# Myocardial inflammatory signatures in HFpEF: cross-cohort consistency and Mendelian randomization evidence

**DOI:** 10.64898/2026.12.11.26370211

**Authors:** Huizi Feng, Yankai Guo, Xiaohong Gu, Huanmei Du, Yujiao Zhang, Shirui Li, Baopeng Tang, Jiang-Hua Zhang

**Affiliations:** Department of Cardiac Pacing and Electrophysiology, The First Affiliated Hospital of Xinjiang Medical University, Urumqi 830011, China

**Author notes:** Corresponding author: Jiang-Hua Zhang, Department of Cardiac Pacing and Electrophysiology, The First Affiliated Hospital of Xinjiang Medical University, Urumqi 830011, China. Huizi Feng and Yankai Guo contributed equally to this work.

**Keywords:** heart failure with preserved ejection fraction, myocardial inflammation, transcriptomics, single-nucleus RNA sequencing, Mendelian randomization

## Abstract

**Background:** Myocardial inflammatory findings in heart failure with preserved ejection fraction (HFpEF) vary across cohorts, and the contribution of control-tissue provenance and circulating inflammatory proteins remains uncertain. We evaluated cross-dataset consistency and used genetic analyses as supporting evidence.

**Methods:** We analysed three myocardial datasets from two independent patient sources: an independent left-ventricular bulk cohort (Ye/Meyer 2023; 29 available samples, re-quantified in-house) and a shared-source right-ventricular bulk cohort (Hahn 2021) plus a single-nucleus cohort (Hahn/Chaffin 2026; 19 HFpEF vs 24 controls). Curated inflammatory and extracellular-matrix panels, preranked Reactome enrichment, and direction-concordant genes were compared. Bidirectional two-sample Mendelian randomization (MR) evaluated 91 circulating inflammatory proteins against trans-ethnic HFpEF, Biobank Japan HFpEF, and HFrEF GWAS. Colocalization was restricted to nine nominally associated candidate proteins; cis-pQTL drug-target MR assessed selected axes.

**Results:** No consistent canonical pro-inflammatory activation was detected across datasets. In Hahn, 106 of 110 significant Reactome pathways were down-regulated, but interferon-alpha/beta signalling was among four up-regulated exceptions. In Meyer, no inflammatory-panel gene reached FDR <0.1, although FCGR activation and regulation of IFNG signalling were enriched. CCL2, CXCL2 and CSF1 were directionally down-regulated, and IL34 and IL32 up-regulated, wherever detectable; IL33, IL15 and CCL5 were increased mainly in the two shared-source right-ventricular datasets and were near null in Meyer. Of 3,625 direction-concordant genes, only 16 were significant in both bulk cohorts, reflecting markedly unequal statistical power. MR identified no FDR-significant protein-HFpEF association in either ancestry stratum or in reverse. Nominal CX3CL1 and IL20 signals did not survive correction. No evaluable candidate locus supported colocalization (PP.H4 >0.75); seven candidates were uninterpretable because outcome GWAS coverage omitted their low-frequency exposure signals. Higher genetically predicted IL-10 was nominally protective, whereas other evaluable drug-target proxies were null. Typical instruments provided 80% power at per-SD odds ratios of approximately 1.12.

**Conclusions:** HFpEF myocardial inflammatory transcription is heterogeneous and sensitive to cohort and control-source effects rather than uniformly activated. Genetic analyses did not support moderate causal effects of circulating inflammatory proteins, but do not exclude smaller, weakly instrumented, local, or drug-specific effects. These findings calibrate hypotheses.

## 1. Background

Heart failure with preserved ejection fraction (HFpEF) accounts for approximately half of all heart failure hospitalizations, and its prevalence continues to rise with population ageing and the growing burden of metabolic and hypertensive comorbidity [1]. Since the proposal that coronary microvascular endothelial inflammation links comorbidities to myocardial dysfunction in HFpEF [2], the inflammation hypothesis has shaped two decades of mechanistic research and therapeutic development, yet no anti-inflammatory strategy has improved HFpEF outcomes: disease-modifying pharmacotherapy was neutral or marginal in PARAGON-HF [3] (which targeted the renin-angiotensin-aldosterone and neprilysin systems rather than inflammation), tumour-necrosis-factor blockade failed in chronic heart failure in ATTACH and RENEWAL [4] (not HFpEF-specific trials), and interleukin-1beta inhibition with canakinumab reduced atherosclerotic events but had neutral effects on heart-failure endpoints in CANTOS [5] (an atherosclerosis trial, not an HFpEF trial). Whether inflammation is a driver, a bystander, or a misread signal in stable-phase HFpEF remains genuinely unresolved.

Transcriptomic evidence is internally contradictory. Bulk RNA-sequencing studies of HFpEF myocardium have variously reported pro-inflammatory, profibrotic, or metabolically quiescent signatures, but they differ systematically in the provenance of their control myocardium - explanted donor hearts versus myocardium from patients undergoing coronary artery bypass grafting (CABG) - which alone can flip the direction of extracellular-matrix and stress-response gene sets. Single-nucleus RNA-sequencing studies, with single-cell resolution, have instead described a low-grade inflammatory and profibrotic milieu. Crucially, none of these layers addresses causality: elevated circulating inflammatory biomarkers may reflect comorbidity-driven systemic inflammation rather than myocardial disease activity, and previous Mendelian randomization (MR) studies of inflammatory proteins have used all-cause heart failure as the outcome, without HFpEF specificity, without bidirectional testing, and without an HFrEF comparator.

The field therefore lacks a study that assesses the cross-cohort consistency of the myocardial inflammation question and its sensitivity to control-tissue provenance within a single analytical framework, with an explicit genetic evidence layer. This matters therapeutically: if myocardial pro-inflammatory transcription is not consistent across cohorts and circulating inflammatory proteins lack causal support in HFpEF, broad anti-inflammatory strategies rest on weak mechanistic ground, whereas targeted modulation of specific remodelling axes might still be rational.

Here, we analyse three human myocardial transcriptomic datasets - two bulk and one single-nucleus, spanning two independent patient sources - together with a comprehensive two-sample MR analysis of 91 circulating inflammatory proteins against HFpEF-specific outcomes in trans-ethnic and East Asian strata plus an HFrEF comparator. By triangulating transcriptomic evidence across resolutions with genetic inference and drug-target simulation, we assess the consistency of the myocardial inflammation transcriptional signature in HFpEF and calibrate the strength of the causal evidence.

## 2. Methods

### 2.1 Study design and data sources

This retrospective cross-cohort consistency study combined three published human myocardial transcriptomic datasets from two independent patient sources with publicly available GWAS summary statistics (Table 1); no new human or animal experiments were performed. The Hahn cohort profiled right-ventricular (RV) septal endomyocardial biopsies from 41 HFpEF patients and 24 donor hearts by bulk RNA sequencing [6]. The second cohort, reported by Ye, Meyer and colleagues (hereafter the Meyer cohort), profiled left-ventricular (LV) epicardial biopsies from HFpEF patients and patients with preserved ejection fraction undergoing coronary artery bypass grafting (CABG) [7]. DEE2 STAR count matrices were independently re-analysed in-house; 29 of 30 samples were available because DEE2 lacked SRR24421161 (control CR_04), leaving 16 HFpEF and 13 controls. The Hahn/Chaffin single-nucleus cohort included 19 HFpEF and 24 control RV samples and 48,866 nuclei after quality control [8]. All 19 analysed HFpEF participants and 20 of 24 controls in the single-nucleus cohort also appeared in the Hahn bulk cohort [8]; these are therefore three datasets but only two independent patient sources. For genetic analyses we used SCALLOP consortium Olink Target 96 Inflammation pQTL GWAS for 91 circulating proteins (GCST90274758-GCST90274848; European ancestry, n approximately 14,734) [9]. Outcomes were HFpEF trans-ethnic meta-analysis (GCST90654629; 26,743 cases and 456,520 controls), Biobank Japan HFpEF (GCST90668011; 7,154 cases and 197,577 controls), and HFrEF meta-analysis (GCST90654628) [21]. The Biobank Japan sample partly overlaps the trans-ethnic meta-analysis and is treated as an ancestry-stratified supportive analysis, not an independent replication.

**Table 1.** Overview of the cohorts and genome-wide association datasets used in this study.

| Dataset | Design and assay | Sample size | Key features |
|---|---|---|---|
| Hahn 2021 bulk cohort (Circulation 2021) [6] | RV septal endomyocardial biopsies; bulk RNA-seq; HFpEF vs donor hearts | 41 HFpEF vs 24 donors | Published differential-expression results; in-house preranked Reactome GSEA; shared patient source with snRNA-seq |
| Ye/Meyer 2023 bulk cohort (Circ Heart Fail 2023) [7] | LV epicardial biopsies; bulk RNA-seq; HFpEF vs CABG surgical controls | 29 of 30 samples available in DEE2: 16 HFpEF vs 13 controls | Independent in-house limma-voom re-quantification and preranked Reactome GSEA |
| Hahn/Chaffin 2026 single-nucleus cohort (Circ Res 2026) [8] | RV myocardium; single-nucleus RNA-seq; HFpEF vs controls | 19 HFpEF vs 24 controls; 48,866 nuclei | Published cell-type proportions, differential expression and pathway scores; shared patient source with Hahn bulk |
| HFpEF trans-ethnic meta-analysis [21] | GCST90654629; genome-wide HFpEF association meta-analysis | 26,743 cases vs 456,520 controls | Primary MR outcome; harmonised GRCh38 summary statistics |
| Biobank Japan HFpEF [21] | GCST90668011; Japanese-ancestry HFpEF GWAS | 7,154 cases vs 197,577 controls | East Asian stratum; partly included in the trans-ethnic meta-analysis |
| HFrEF meta-analysis [21] | GCST90654628; genome-wide HFrEF association meta-analysis | 23,749 cases vs 456,520 controls | Phenotypic comparator outcome |
| Olink Target 96 Inflammation pQTL GWAS [9] | GWAS of 91 circulating inflammatory proteins; SCALLOP consortium | European ancestry; n approximately 14,734 | GCST90274758-GCST90274848; GRCh37 exposure statistics |

### 2.2 Independent re-quantification of the Meyer bulk cohort

The 29 available Meyer count columns were analysed with limma-voom [14]. Following the source-study filtering rule, genes with counts per million (CPM) >0.5 in at least one sample were retained rather than applying filterByExpr. Differential expression between HFpEF and control was tested with empirical Bayes moderation, and P values were adjusted by the Benjamini-Hochberg (BH) procedure. The significance threshold was FDR <0.1, with FDR <0.05 considered strongly significant. The missing DEE2 sample was not imputed. A separate GSVA single-sample enrichment analysis of 14 immune-cell marker signatures was conducted as an exploratory deconvolution analysis; it is not the Reactome pathway analysis reported below.

### 2.3 Inflammatory and extracellular-matrix gene panels

To compare inflammation-related transcription across cohorts on identical gene sets, we used the 49-gene inflammatory panel previously curated in the Meyer study (its published Table 2) and a curated 29-gene extracellular-matrix panel. Panel genes were extracted from each cohort’s differential-expression results with their direction and significance, and from the single-nucleus cohort they were summarized by major cardiac cell types (cardiomyocytes, fibroblasts, endothelial cells, pericytes, endocardial cells, and leukocytes).

### 2.4 Gene-set enrichment analyses

Both bulk cohorts were analysed in-house using fgsea preranked gene-set enrichment analysis (GSEA) against Reactome pathways from the MSigDB C2:CP:REACTOME collection retrieved with msigdbr (release 2022.1) [16]. Hahn genes were ranked by published log2 fold-change and Meyer genes by the moderated limma t statistic. Single-nucleus pathway scores were taken from the published Reactome analyses of pseudo-bulked cell types [8]. A pathway was described as directionally concordant only when its normalized enrichment score (NES) had the same sign across datasets; this direction criterion was not treated as proof of reproducible significance.

### 2.5 Direction-concordant gene set and functional enrichment

A direction-concordant gene set was defined as genes with the same effect direction in both bulk cohorts and cohort-specific significance in at least one. A stringent 16-gene core required significance in both bulk cohorts. Concordance with single-nucleus pseudo-bulk results was then evaluated. Functional enrichment was tested with clusterProfiler [15] against Gene Ontology biological-process terms, using the 12,816 genes detected in both bulk cohorts as the universe. Because Hahn had substantially greater statistical power than Meyer, the size of the direction-concordant set was interpreted descriptively; primary cross-cohort emphasis was placed on the dual-significant core and pathway-level results.

### 2.6 Two-sample Mendelian randomization

Genetic instruments for each of the 91 inflammatory proteins were SNPs associated at P <5 x 10-8 in the corresponding Olink GWAS, clumped for linkage disequilibrium (r2 <0.001 within 10 Mb, European reference panel) using the OpenGWAS REST API. Exposure statistics were annotated on GRCh37 and outcome statistics on GRCh38; harmonization therefore matched variants by rsID and aligned effect alleles using a custom harmonisation function, not chromosome-position matching. No linkage-disequilibrium proxy retrieval was used. Palindromic SNPs with ambiguous allele frequencies were excluded, and instruments required F >=10. Panel-wide forward MR and the relaxed-threshold reverse MR required at least three harmonised instruments and used inverse-variance-weighted random-effects (IVW-RE) regression, complemented by MR-Egger, weighted median, weighted mode and simple mode [10,12]. No panel-wide estimates were produced for exposures with fewer than three instruments. Wald ratios and fixed-effect IVW for one or two instruments were reserved for cis-pQTL drug-target analyses (Methods 2.7). Heterogeneity, MR-Egger intercept, I2GX and leave-one-out analyses were used where estimable. A prespecified relaxed threshold of P <1 x 10-5 admitted all 91 proteins to sensitivity analyses. Reverse MR used HFpEF as exposure. Only two independent genome-wide-significant HFpEF variants were available (rs61303432, F=65.6; rs11642015, F=50.3), below the three-instrument threshold; the prespecified relaxed reverse analysis therefore used 29 harmonised instruments. Estimation used MendelianRandomization version 0.10.0; OpenGWAS supplied clumping and GWAS access [11]. Reporting follows STROBE-MR [20].

### 2.7 Colocalization and drug-target Mendelian randomization

Colocalization was not performed for every protein. It was restricted to nine proteins with IVW-RE P <0.05 in relaxed-threshold forward MR (CD6, CXCL11, FGF19, FGF5, IL20, NTF3, SULT1A1, TNFRSF11B and TNFSF12) and to selected drug-target loci. Using coloc.abf [13], variants within +/-500 kb of the sentinel variant were matched by rsID, with priors p1=p2=1 x 10-4 and p12=1 x 10-5. PP.H4 >0.75 was prespecified as supportive of a shared causal variant. Loci for which outcome GWAS coverage omitted the exposure signal were classified as not assessable rather than negative. Drug-target cis-pQTL instruments were defined within the encoding gene body +/-100 kb on GRCh37, at P <5 x 10-8 and F >=10, with liberal clumping (r2 <0.1, 1,000 kb). Single instruments used Wald ratios and multiple instruments fixed-effect IVW. Estimates represent genetically predicted higher circulating protein levels, not pharmacological inhibition. Targets without eligible instruments were non-evaluable.

### 2.8 Statistical analysis and power of the Mendelian randomization

Unless otherwise stated, tests were two-sided and P values were adjusted by BH-FDR across the relevant family. Transcriptomic significance thresholds were FDR <0.05 for Hahn and FDR <0.1 for Meyer; MR significance was FDR <0.05 per outcome across the 91 proteins. Analyses used R with limma, edgeR, fgsea, msigdbr, clusterProfiler, MendelianRandomization and coloc [13–16].

Power of the two-sample MR Wald estimator was approximated with a non-centrality parameter framework, propagating ratio-estimator variance by the first-order delta method as Var(beta) = (1/n_cases + 1/n_controls)/R2 + beta-squared x (1 - R2)/(n_exp x R2), where R2 is the total variance in circulating protein level explained by instruments and n_exp=14,734 [18,19]. Power was computed as Phi(|beta|/SE - 1.96) for a two-sided alpha=0.05 test using effective case-control sample sizes (25,262 for the HFpEF and HFrEF meta-analyses; 6,904 for Biobank Japan). Because protein-specific pQTL R2 values were not uniformly available, scenarios of R2=1%, 2% and 5% were complemented by protein-specific R2 back-calculated from observed F statistics.

## 3. Results

**Figure 1.**
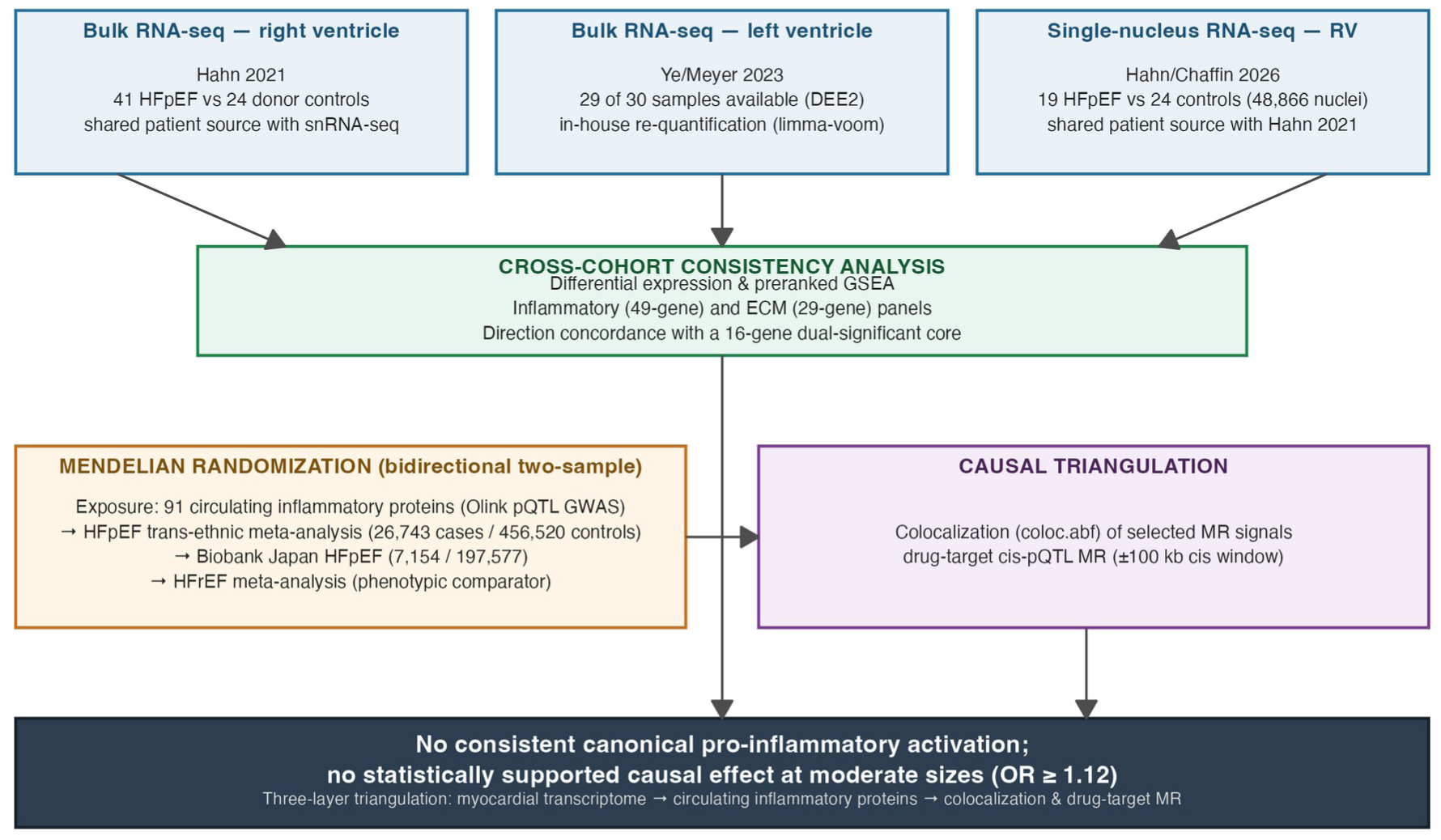
Study design. Three myocardial transcriptomic datasets (two independent patient sources) feed a cross-resolution consistency analysis; a three-layer genetic framework (two-sample MR of 91 circulating inflammatory proteins against three heart-failure outcomes, colocalization, and drug-target cis-MR) provides supporting causal evidence.

### 3.1 Directional discordance between bulk cohorts reflects control-tissue provenance

Independent re-quantification of the 29 available Meyer samples yielded 360 differentially expressed genes at FDR <0.1 (285 up-regulated and 75 down-regulated after gene-symbol de-duplication). NPPA (log2FC +2.066, FDR=0.355), NPPB (+2.350, FDR=0.503) and COL1A1 (+0.56, FDR=0.733) had positive point estimates but did not reach significance. Their direction therefore does not support an absence of stress or fibrosis biology; rather, the small control group and surgical CABG comparators limit precision and may attenuate case-control contrasts. Hahn used donor hearts whereas Meyer used surgical controls with cardiovascular disease, so direction reversals in stress-response and extracellular-matrix programmes must be interpreted in light of control provenance (Figure 2).

**Figure 2a.**
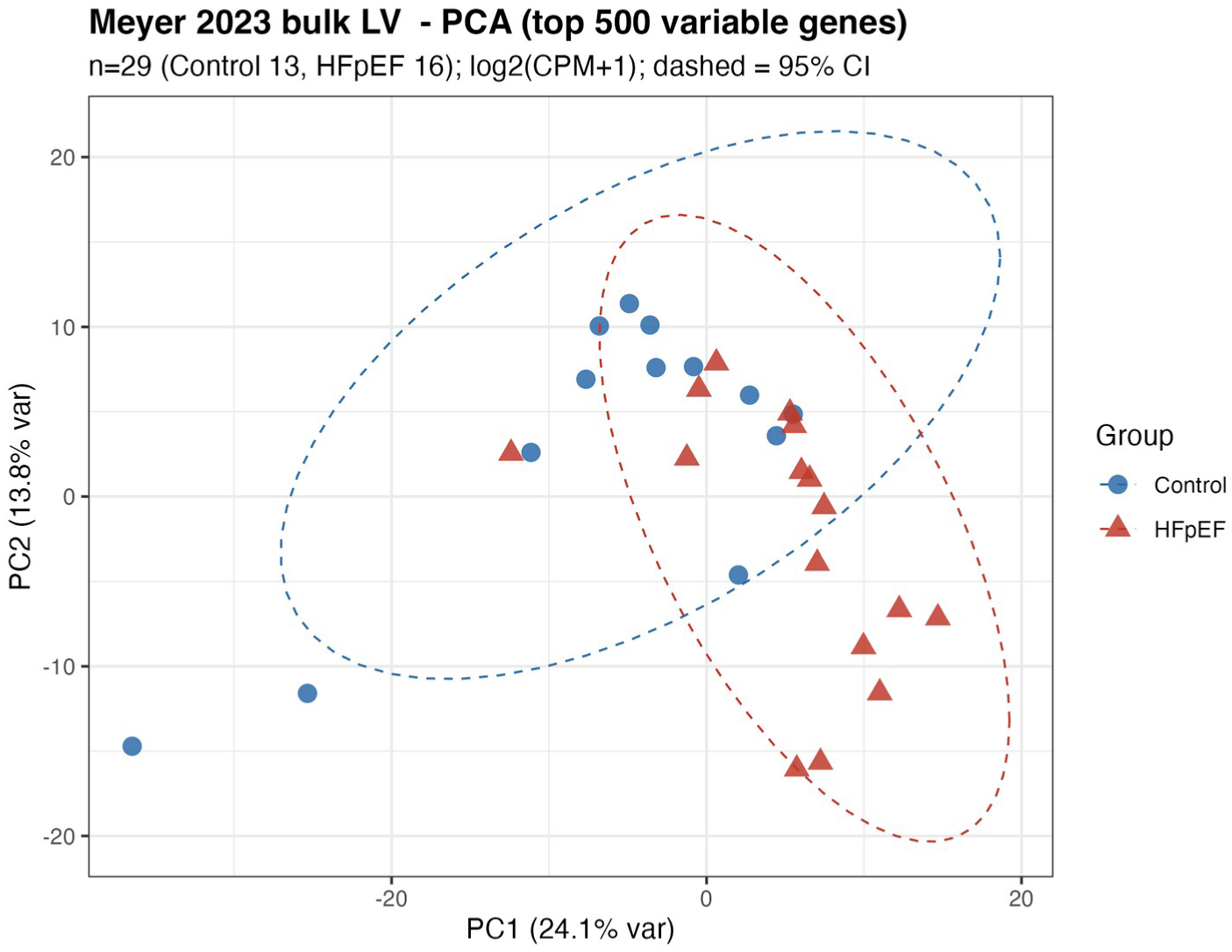
Principal-component analysis of the 29 available Meyer samples (16 HFpEF and 13 controls).

**Figure 2b.**
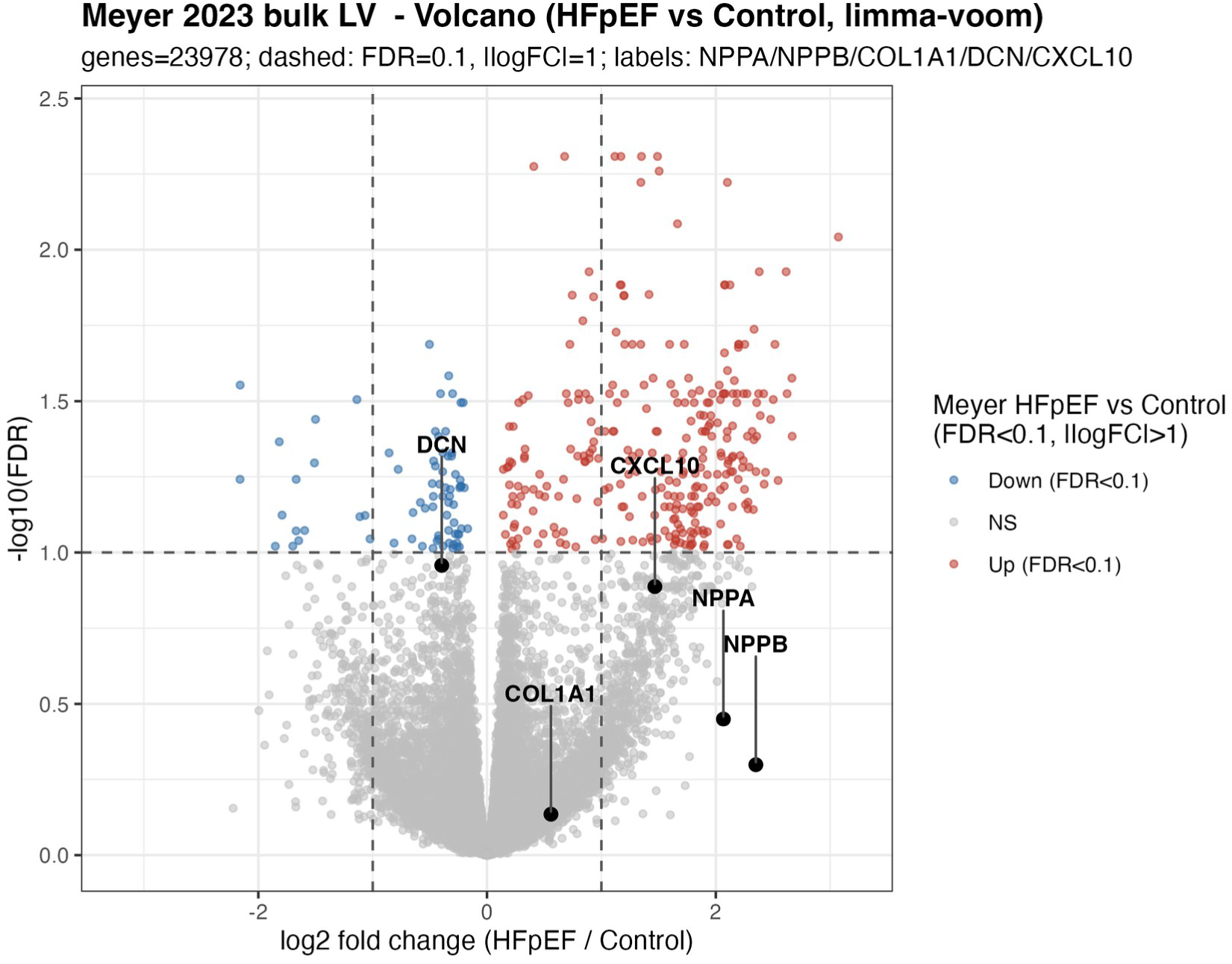
Volcano plot of Meyer re-quantification: 360 genes at FDR <0.1 (285 up, 75 down). NPPA, NPPB and COL1A1 had positive but non-significant estimates.

### 3.2 Cross-dataset consistency with pathway-level exceptions

Of the 49 curated inflammatory genes, 16 were detectable in Hahn, 37 in Meyer and 16 in single-nucleus pseudo-bulk data; 11 were undetected in all three sources. Detection and power therefore constrain any claim of uniform absence. Hahn had 110 significant Reactome pathways, of which 106 were down-regulated and four up-regulated. The exceptions included interferon-alpha/beta signalling (NES=1.645, FDR=0.041), two respiratory electron-transport pathways and collagen-fibril assembly. None of the 49 panel genes reached FDR <0.1 in Meyer, but its inflammatory-theme pathways were not uniformly null: FCGR activation (NES=2.034, FDR=0.00636) and regulation of IFNG signalling (NES=1.914, FDR=0.0493) were positive exceptions among 84 pathways. In the single-nucleus dataset, tissue-level pseudo-bulk comparisons did not show consistent canonical activation, while the source study reported cell-type-restricted immune and antigen-presentation changes that our analysis does not capture (Figure 3).

**Figure 3.**
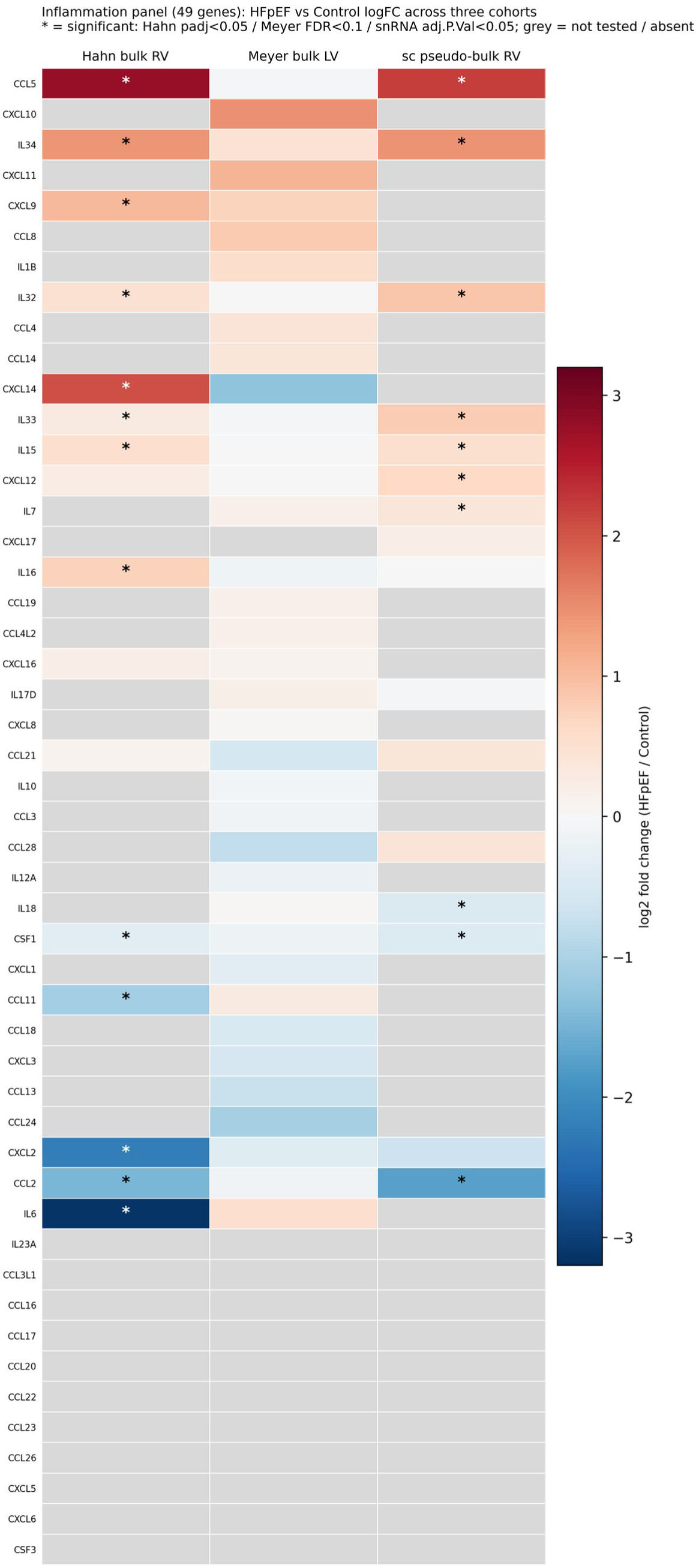
Directions and significance of the curated 49-gene inflammatory panel across three datasets. Blank entries indicate genes not detectable in a dataset; significance is cohort-specific and direction alone is not independent replication.

### 3.3 Gene-specific inflammatory patterns vary by dataset

CCL2, CXCL2 and CSF1 were directionally down-regulated in every dataset where detectable, although CXCL2 was not significant in single-nucleus data and none was significant in Meyer. IL34 and IL32 were directionally up-regulated in all detectable datasets, again without Meyer significance. CXCL9 was up-regulated in both bulk cohorts but undetected in single-nucleus pseudo-bulk data. IL6 was strongly down-regulated in Hahn (log2FC=-3.143) but near null in Meyer (+0.542) and undetected in single-nucleus data. IL18 was undetected in Hahn, near null in Meyer (+0.035) and down-regulated in single-nucleus data (-0.469).

IL33, IL15 and CCL5 were significantly up-regulated in Hahn and single-nucleus data but close to zero and non-significant in Meyer. Because the former datasets share patients, their agreement is not independent replication and may partly reflect RV- or programme-specific biology. CXCL14 was up-regulated in Hahn and down-regulated non-significantly in Meyer, but undetected in single-nucleus data. These results support heterogeneous inflammatory remodelling rather than a single cross-cohort pro-inflammatory or reparative programme.

### 3.4 Extracellular-matrix direction is sensitive to control provenance

P4HA1 was significant in all three datasets but down-regulated in Hahn and single-nucleus data and up-regulated in Meyer, illustrating a direction reversal between donor/non-surgical and surgical comparators. Six other matrix genes (DCN, PRELP, TIMP1, TIMP3, MMP2 and MMP14) were directionally down-regulated in all three datasets; however, none was significant in Meyer, MMP2 was not significant in single-nucleus pseudo-bulk data, and TIMP1 was not significant in its dominant cell type. These are concordant directions, not three-dataset significant replication. POSTN was strongly up-regulated in single-nucleus data, with 90.4% of attributed myocardial expression from endocardial cells, the only significantly expanded compartment. This is a cell-of-origin enrichment signal without spatial coordinates and requires independent validation (Figure 4).

**Figure 4.**
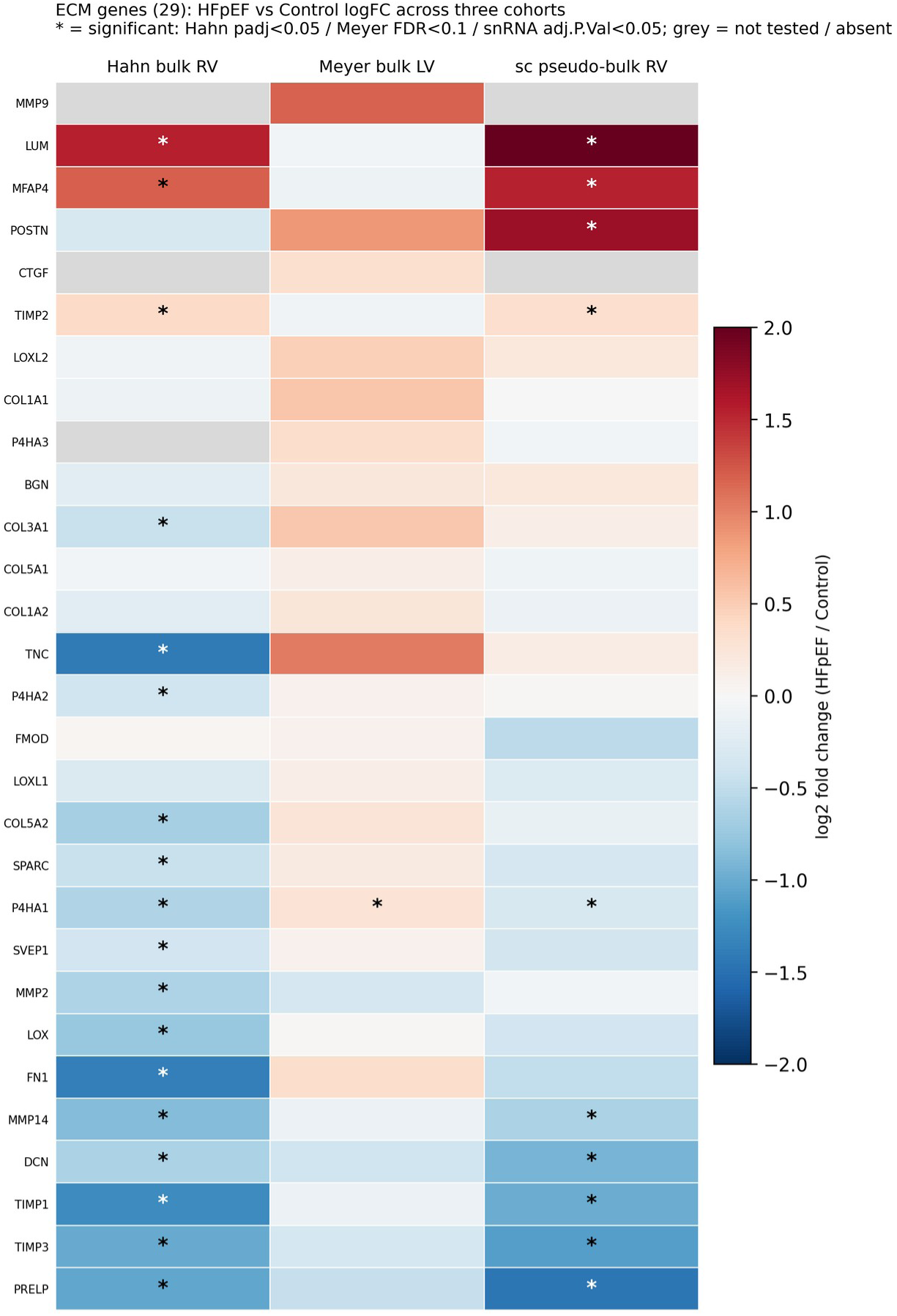
The 29-gene extracellular-matrix panel. P4HA1 reverses direction across control sources. Six additional genes show concordant down-regulation but not uniform significance.

### 3.5 Direction-concordant genes and a 16-gene dual-significant core

The direction-concordant set contained 3,625 genes (2,032 down-regulated and 1,593 up-regulated), of which 2,541 had the same direction in single-nucleus pseudo-bulk data, 1,483 were also significant there, and 715 were discordant. Significance in at least one bulk cohort came from Hahn alone for 3,592 genes, Meyer alone for 17, and both for only 16. This imbalance shows that the large set is driven mainly by Hahn power and that same-direction estimates can occur by chance; it should not be read as 3,625 independently replicated genes.

The dual-significant core comprised GSN, SCAMP5, PSMA7, RIPOR3, TSPAN9, PMP22, CTDSP2, TMA7, RGL3, NMT2, CADPS2, ADGRA3, JAM3, TCP11L1, SCN2B and EMC2; 15 were directionally concordant with single-nucleus data. All 22 significant Gene Ontology terms were on the down-regulated side, spanning development, hormone response, metabolic response and cardiac epithelial-to-mesenchymal transition; the up-regulated set had no significant enrichment. Cross-cohort emphasis is therefore placed on this small core and pathway-level patterns, not the size of the broader direction-concordant set.

### 3.6 Mendelian randomization provides no FDR-significant HFpEF association

Under the stringent threshold, 26, 31 and 26 proteins had at least three instruments for trans-ethnic HFpEF, Biobank Japan HFpEF and HFrEF, respectively. For trans-ethnic HFpEF, 39 proteins had one or two instruments and 26 had none; corresponding counts were 38 and 22 for Biobank Japan and 39 and 26 for HFrEF. No protein-HFpEF association survived FDR <0.05 in either ancestry stratum. Relaxed-threshold analyses admitted all 91 proteins but likewise yielded no FDR-significant association. Reverse MR used 29 relaxed-threshold instruments because only two independent variants were available at genome-wide significance; none of 91 reverse associations survived correction.

CX3CL1 showed nominal protective associations under the main instrument definition (trans-ethnic OR=0.816, 95% CI 0.688-0.968, P=0.0199, FDR=0.378; Biobank Japan OR=0.578, 95% CI 0.397-0.839, P=0.0040, FDR=0.123), with attenuation under relaxed thresholds. IL20 appeared only under relaxed thresholds (trans-ethnic beta=-0.2177, P=0.00249, FDR=0.226; Biobank Japan beta=-0.2298, P=0.0138, FDR=0.418). Neither is a confirmed causal signal. Nominal HFrEF associations also failed FDR correction. The transcriptome-MR overlap is descriptive: local myocardial expression and circulating protein instruments need not measure the same biology.

At OR=1.10 per SD, trans-ethnic HFpEF power was 32%, 57% and 92% under R2 scenarios of 1%, 2% and 5%, respectively (12%, 20% and 42% in Biobank Japan). Protein-specific R2 from F statistics (median 2.5%, range 0.8%-20.1%) yielded median power of 67% at OR=1.10 and a median OR of approximately 1.12 detectable with 80% power. Power was limited for smaller effects and weakly instrumented proteins; the null findings therefore bound typical moderate effects rather than exclude all causal effects.

### 3.7 Candidate-locus colocalization and drug-target analyses

Colocalization was performed for nine nominal candidate proteins rather than the full panel. No evaluable candidate locus met PP.H4 >0.75. For CD6, PP.H1 was 0.939 in Biobank Japan and 0.972 in the trans-ethnic analysis, supporting an exposure-only association rather than a shared HFpEF signal; PP.H4 was 0.020 and 0.005, respectively. FGF5 had PP.H4=0.533 in Biobank Japan and 0.390 in the trans-ethnic analysis, below the support threshold. The other seven proteins (CXCL11, FGF19, IL20, NTF3, SULT1A1, TNFRSF11B and TNFSF12) were not assessable because none of their low-frequency exposure-signal variants was covered in the matched outcome data. These are coverage failures, not evidence against colocalization or causality.

Drug-target estimates were oriented to genetically predicted higher protein levels. Higher IL-10 showed nominal protective associations using one cis instrument (trans-ethnic OR=0.712, P=0.0208; Biobank Japan OR=0.218, P=0.0453), without multiple-testing support or sufficient instruments for robust pleiotropy assessment. CCL2 was evaluable only in Biobank Japan (two cis instruments; OR=1.077, P=0.671); no eligible instrument supported its trans-ethnic HFpEF or HFrEF analyses. CSF1, IL18 and IL15RA analyses did not provide statistical support for HFpEF effects, and IL6, IL33 and TNF were non-evaluable. These protein-oriented estimates must not be relabelled as inhibition effects or used to explain clinical-trial outcomes.

## 4. Discussion

This study evaluated the cross-dataset consistency of myocardial inflammatory transcription in HFpEF, its sensitivity to control-tissue provenance, and supporting genetic evidence. The data do not support a uniform canonical pro-inflammatory programme across datasets. Instead, they show heterogeneous down-regulation and remodelling, important pathway-level exceptions, and strong dependence on gene detection, patient overlap and statistical power. Control-source sensitivity is most clearly illustrated by P4HA1, whereas CCL2, CXCL2, CSF1, IL34 and IL32 show more consistent directions wherever detectable. IL33, IL15 and CCL5 should not be presented as independently replicated across patient sources because their shared-direction significance occurs in the overlapping Hahn datasets and not in Meyer.

The genetic layer did not identify FDR-significant associations between 91 circulating inflammatory proteins and HFpEF in either ancestry stratum or in reverse. For typically instrumented proteins, power was adequate for per-SD odds ratios around 1.12 or greater. Candidate-locus colocalization and selected cis-pQTL analyses did not add statistically supported HFpEF targets, but their scope was limited: only nine nominated candidate proteins underwent panel-wide candidate colocalization, seven were uninterpretable owing to outcome coverage, and drug-target instruments estimate lifelong higher protein levels rather than therapeutic inhibition. Accordingly, the results bound some moderate circulating-protein effects but neither prove absence of local myocardial inflammation nor exclude small, weakly instrumented or drug-specific effects.

CX3CL1, IL20 and higher genetically predicted IL-10 remain hypothesis-generating only. Their nominal estimates did not survive multiple-testing correction, and the local-systemic divergence for genes such as CCL2 cautions against equating myocardial transcripts with circulating protein causality. The therapeutic interpretation is therefore deliberately restrained: the data do not justify broad claims that inflammation is non-causal or that any particular reparative axis is ready for intervention. They instead motivate adequately powered, cell-type-resolved and prospectively phenotyped studies.

Several limitations are central. The Meyer analysis included 29 of 30 samples because one control was unavailable in DEE2, and its FDR <0.1 threshold and surgical controls limit comparability with donor-controlled Hahn data. Hahn bulk and single-nucleus datasets share 19 HFpEF participants and 20 controls; Biobank Japan partly overlaps the trans-ethnic GWAS. Direction-concordant genes can arise by chance, and 3,592 of 3,625 were significant only in Hahn, so the broad set is descriptive and the 16-gene dual-significant core is the more defensible cross-cohort result. Single-nucleus pseudo-bulk summaries miss immune-cell-restricted inflammatory and antigen-presentation changes reported by the source study. Only RV single-nucleus data were available, and atrial-fibrillation labels did not permit stratified analysis [17]. MR power remains limited for small effects and weak instruments, reverse MR required a relaxed threshold, candidate colocalization was not comprehensive, and seven loci lacked informative outcome coverage. Finally, Olink proteins are circulating measures, not direct readouts of myocardial cytokine activity.

## 5. Conclusions

Across three myocardial datasets from two independent patient sources, HFpEF showed no consistent canonical pro-inflammatory transcriptional activation, but inflammatory patterns were heterogeneous and sensitive to control source, gene detection and unequal cohort power. MR did not identify statistically supported causal effects of circulating inflammatory proteins at typical moderate effect sizes. Candidate colocalization and drug-target analyses were limited in coverage and do not exclude local, small or intervention-specific effects. These findings calibrate the evidence base and prioritize better-controlled replication rather than closing the inflammation question.

## Supporting information

Supplementary Tables S1-S6 and STROBE-MR checklist

## Data Availability

All data analysed in this study are publicly available. Myocardial transcriptomic data: published differential-expression results of the Hahn 2021 bulk cohort as released by the authors, with in-house preranked Reactome GSEA; raw STAR count matrices of the Meyer 2023 cohort via the DEE2 reprocessed-quantification repository; and cell-type proportions, cell-type differential-expression results, and pathway scores of the Hahn/Chaffin single-nucleus cohort (Broad Single Cell Portal, study SCP3342; Circ Res 2026). Genetic data: GWAS summary statistics for the 91 circulating inflammatory proteins (EBI GWAS Catalog accession series GCST90274758 et seq.) and the heart-failure outcomes via OpenGWAS/IEU and the Biobank Japan. Analysis scripts and complete result tables are available in the Science Data Bank (ScienceDB, https://www.scidb.cn), DOI 10.57760/sciencedb.01b9e (CSTR 31253.11.sciencedb.01b9e).

https://doi.org/10.57760/sciencedb.01b9e

## Declarations

### Ethics approval and consent to participate

This study re-analysed published, de-identified human datasets (myocardial transcriptomic cohorts and publicly available GWAS summary statistics). No new human or animal experiments were performed. Ethical approval for the original studies was obtained by the respective investigators, as described in the source publications. As no primary data were collected for this study, institutional ethics approval for the re-analysis was not required.

### Consent for publication

Not applicable.

### Authors’ contributions

HZF and YKG contributed equally to this work. HZF and YKG: data curation, formal analysis, investigation, methodology, software, visualization, writing - original draft. XGH, HMD, YJZ and LSR: validation, visualization, writing - review and editing. TBP: resources, supervision. ZJH: conceptualization, methodology, project administration, supervision, writing - review and editing. All authors read and approved the final manuscript.

## Acknowledgements

We thank the investigators of the Hahn, Meyer, and Hahn/Chaffin cohorts, and the OpenGWAS/IEU, EBI GWAS Catalog, and Biobank Japan teams, for making their data and results publicly available.

