## Supplementary Tables S1-S6 and STROBE-MR checklist for "Myocardial inflammatory signatures in HFpEF: cross-cohort consistency and Mendelian randomization evidence"

| Sheet | Description | Source CSV (relative to project) | Data rows |
| --- | --- | --- | --- |
| S1_Inflammation | S1. Three-dataset comparison of the 49-gene inflammatory panel. | Internal result CSV; exact source path recorded in build_supplementary_v17.py | 49 |
| S2_ECM | S2. Three-dataset comparison of the 29-gene extracellular-matrix panel. | Internal result CSV; exact source path recorded in build_supplementary_v17.py | 29 |
| S3_DirectionSet | S3a. Full 3,625-gene direction-concordant set and 16-gene dual-significant core. | 03_results/robust_core_geneset.csv | 3625 |
| S3_Summary | S3b. Direction-concordant set summary. | 03_results/robust_geneset_summary.csv | 11 |
| S3_GO | S3c. Gene Ontology enrichment of the direction-concordant set. | 03_results/go_enrichment_robust_geneset.csv | 11048 |
| S4_Forward_meta | S4a. Stringent-threshold forward MR: trans-ethnic HFpEF. | 03_results/mr/mr_forward_HFpEFmeta.csv | 156 |
| S4_Forward_BBJ | S4b. Stringent-threshold forward MR: Biobank Japan HFpEF. | 03_results/mr/mr_forward_HFpEF_BBJ.csv | 186 |
| S4_Forward_HFrEF | S4c. Stringent-threshold forward MR: HFrEF comparator. | 03_results/mr/mr_forward_HFrEFmeta.csv | 156 |
| S4_Sens_meta | S4d. Relaxed-threshold forward MR: trans-ethnic HFpEF. | 03_results/mr/sensitivity/mr_forward_sens_HFpEFmeta.csv | 546 |
| S4_Sens_BBJ | S4e. Relaxed-threshold forward MR: Biobank Japan HFpEF. | 03_results/mr/sensitivity/mr_forward_sens_HFpEF_BBJ.csv | 546 |
| S4_Sens_HFrEF | S4f. Relaxed-threshold forward MR: HFrEF comparator. | 03_results/mr/sensitivity/mr_forward_sens_HFrEFmeta.csv | 546 |
| S4_Sens_Wald | 0 data rows: all 91 proteins had >=3 instruments at P<1e-5; no 1–2-IV forward sensitivity estimates were required. | 03_results/mr/sensitivity/mr_forward_sens_wald_1to2IV.csv | 0 |
| S4_Reverse | 0 data rows: only 2 independent stringent HFpEF variants were available, below the >=3-IV threshold. | 03_results/mr/mr_reverse_HFpEF_to_cytokines.csv | 0 |
| S4_Reverse_sens | S4i. Relaxed-threshold reverse MR. | 03_results/mr/sensitivity/mr_reverse_sens.csv | 91 |
| S4_Reverse_Wald | 0 data rows: all 91 relaxed-threshold reverse analyses had >=3 instruments; no 1–2-IV reverse estimates were required. | 03_results/mr/sensitivity/mr_reverse_sens_wald_1to2IV.csv | 0 |
| S4_IV_summary | S4k. Instrument availability by protein and outcome. | 03_results/mr/iv_summary.csv | 91 |
| S4_Power | S4l. Protein-specific MR power calculations. | 03_results/mr/power/mr_power_by_protein.csv | 1780 |
| S4_Power_summary | S4m. Scenario-level MR power summary. | 03_results/mr/power/mr_power_summary.csv | 30 |
| S5_Coloc | S5a. Candidate-locus colocalization posterior probabilities. | 03_results/mr/coloc/coloc_results.csv | 18 |
| S5_DrugTargetMR | S5b. Cis-pQTL drug-target MR, oriented to higher protein levels. | 03_results/mr/coloc/drugtarget_mr.csv | 22 |
| S5_DrugTargetColoc | S5c. Drug-target locus colocalization. | 03_results/mr/coloc/drugtarget_coloc.csv | 10 |
| S6_TranscriptomeMR | S6. Descriptive overlap between myocardial differential expression and MR results. | 03_results/mr/mr_transcriptome_overlap.csv | 273 |

| gene | mean_CTR_CPM | mean_HFpEF_CPM | fdr_p | hahn_l2fc | hahn_padj | meyer_logFC | meyer_padj | sc_logFC | sc_padj | hahn_sig | meyer_sig | sc_sig |
|---|---|---|---|---|---|---|---|---|---|---|---|---|
| IL1B | 0.3851 | 0.5376 | 0.7868 | | | 0.568099741953318 | 0.834893564073666 | | | | | |
| IL6 | 0.6835 | 0.9751 | 0.6745 | -3.143442244 | 2.69733E-15 | 0.541708371723636 | 0.790752311049151 | | | * | | |
| IL7 | 0.3129 | 0.2797 | 0.976 | | | 0.171299072414113 | 0.95214910594602 | 0.399 | 0.0003516 | | | * |
| IL10 | 0.2665 | 0.1869 | 0.8322 | | | -0.0909190494126284 | 0.975385964065122 | | | | | |
| IL12A | 0.2578 | 0.2131 | 0.8643 | | | -0.183937847911996 | 0.932267915459427 | | | | | |
| IL15 | 4.9894 | 4.9001 | 0.9947 | 0.531015394 | 1.36471E-07 | -0.0171369684652315 | 0.984726819171825 | 0.51 | 0.0004884 | * | | * |
| IL16 | 15.0293 | 12.0188 | 0.5825 | 0.749676876 | 8.70636E-08 | -0.130162655869245 | 0.816670964788601 | -0.004 | 0.9871 | * | | |
| IL17D | 0.3983 | 0.3874 | 0.9851 | | | 0.189349500364839 | 0.922392879650059 | -0.064 | 0.7897 | | | |
| IL18 | 2.5176 | 1.2784 | 0.469 | | | 0.0349970427926026 | 0.985969787339716 | -0.469 | 0.00002935 | | | * |
| IL23A | 0.0706 | 0.0929 | 0.8647 | | | | | | | | | |
| IL32 | 14.0823 | 13.5219 | 0.9748 | 0.476875777 | 0.006861133 | 0.0135294972968512 | 0.985545455969778 | 0.88 | 0.006209 | * | | * |
| IL33 | 8.5082 | 7.8487 | 0.8757 | 0.290346077 | 0.035543254 | -0.0668736082508673 | 0.90385463577394 | 0.819 | 0.0005657 | * | | * |
| IL34 | 1.0356 | 1.353 | 0.5625 | 1.407658918 | 6.08638E-21 | 0.46078709305482 | 0.433325459271277 | 1.449 | 7.112E-08 | * | | * |
| CCL2 | 4.9154 | 4.533 | 0.9051 | -1.47132154 | 1.78382E-10 | -0.11689727493853 | 0.932048502326275 | -1.749 | 0.00009377 | * | | * |
| CCL3 | 0.3286 | 0.3006 | 0.9587 | | | -0.101694561964542 | 0.974587546087911 | | | | | |
| CCL3L1 | 0.1334 | 0.1286 | 0.9845 | | | | | | | | | |
| CCL4 | 0.192 | 0.1893 | 0.9941 | | | 0.412525018102775 | 0.867150847950486 | | | | | |
| CCL4L2 | 0.1179 | 0.1471 | 0.915 | | | 0.173159358877553 | 0.946268971364316 | | | | | |
| CCL5 | 1.2513 | 1.4761 | 0.7694 | 2.786360626 | 1.91724E-19 | -0.0711665221856818 | 0.962893733878253 | 2.207 | 0.00001011 | * | | * |
| CCL8 | 0.2299 | 0.3275 | 0.7048 | | | 0.825664734489992 | 0.649065957937751 | | | | | |
| CCL11 | 0.8289 | 1.1145 | 0.6579 | -1.092047591 | 0.000628526 | 0.282053646220978 | 0.837998768008218 | | | * | | |
| CCL13 | 0.2318 | 0.0882 | 0.6244 | | | -0.715115817523811 | 0.708659184549845 | | | | | |
| CCL14 | 0.2098 | 0.3059 | 0.7627 | | | 0.384919293161828 | 0.877932089931584 | | | | | |
| CCL16 | 0.0691 | 0.0713 | 0.9922 | | | | | | | | | |
| CCL17 | 0.0374 | 0.0244 | 0.8693 | | | | | | | | | |
| CCL18 | 0.2356 | 0.1688 | 0.9228 | | | -0.487512022951677 | 0.846862529049906 | | | | | |
| CCL19 | 0.2033 | 0.1634 | 0.9648 | | | 0.174047999789762 | 0.953709473492194 | | | | | |
| CCL20 | 0.0276 | 0.0071 | 0.8555 | | | | | | | | | |
| CCL21 | 6.7012 | 5.1999 | 0.8132 | 0.112491146 | 0.801543452 | -0.556096738908945 | 0.770937071559827 | 0.39 | 0.6623 | | | |
| CCL22 | 0.0659 | 0.0643 | 0.9964 | | | | | | | | | |
| CCL23 | 0.0285 | 0.0178 | 0.9785 | | | | | | | | | |
| CCL24 | 0.2568 | 0.0618 | 0.4358 | | | -1.0515065419538 | 0.486970805798367 | | | | | |
| CCL26 | 0.009 | 0.0514 | 0.565 | | | | | | | | | |
| CCL28 | 0.462 | 0.3277 | 0.7164 | | | -0.786810183294943 | 0.557368548494728 | 0.421 | 0.05651 | | | |
| CXCL1 | 1.2774 | 0.9655 | 0.7194 | | | -0.333350024730915 | 0.842011451146761 | | | | | |
| CXCL2 | 21.7835 | 19.2811 | 0.9046 | -2.220478558 | 7.085E-16 | -0.379495713013785 | 0.821375325522091 | -0.674 | 0.09355 | * | | |
| CXCL3 | 0.7977 | 0.5684 | 0.6745 | | | -0.525828638350742 | 0.771601339035414 | | | | | |
| CXCL5 | 0.0679 | 0.0868 | 0.9156 | | | | | | | | | |
| CXCL6 | 0.0953 | 0.0938 | 0.9845 | | | | | | | | | |

| gene | mean_CTR_CPM | mean_HFpEF_CPM | fdr_p | hahn_l2fc | hahn_padj | meyer_logFC | meyer_padj | sc_logFC | sc_padj | hahn_sig | meyer_sig | sc_sig |
|---|---|---|---|---|---|---|---|---|---|---|---|---|
| CXCL8 | 0.2114 | 0.4075 | 0.6745 | | | 0.0388037041157525 | 0.99186761609445 | | | | | |
| CXCL9 | 0.9959 | 1.3412 | 0.6745 | 1.031666451 | 0.015351725 | 0.705290449676991 | 0.513806360562492 | | | * | | |
| CXCL10 | 0.2631 | 0.5891 | 0.215 | | | 1.46739798763793 | 0.129641842396601 | | | | | |
| CXCL11 | 0.0286 | 0.143 | 0.3613 | | | 1.09555077234292 | 0.399703880991069 | | | | | |
| CXCL12 | 70.0774 | 70.5659 | 0.8887 | 0.226572408 | 0.164082054 | 0.007415574281472 | 0.990127771869437 | 0.628 | 0.01311 | | | * |
| CXCL14 | 2.0714 | 1.1787 | 0.5671 | 2.055061861 | 1.23203E-10 | -1.28662005886104 | 0.279729314538765 | | | * | | |
| CXCL16 | 2.1066 | 2.0347 | 0.9845 | 0.208675024 | 0.177074309 | 0.122819595654211 | 0.916561419770719 | | | | | |
| CXCL17 | 0.0146 | 0.0109 | 0.9852 | | | | | 0.209 | 0.4021 | | | |
| CSF1 | 15.0473 | 12.7733 | 0.5671 | -0.361987891 | 0.000251331 | -0.166007319792894 | 0.547177683730886 | -0.426 | 0.007642 | * | | * |
| CSF3 | 0.0881 | 0.0261 | 0.6745 | | | | | | | | | |

| gene | hahn_l2fc_pef | hahn_padj_pef | hahn_l2fc_ref | hahn_l2fc_pef_ref | meyer_logFC | meyer_t | meyer_FDR |
|---|---|---|---|---|---|---|---|
| COL1A1 | -0.094821494 | 0.697188662 | 1.270679448 | -1.365500942 | 0.559119122980939 | 1.12842370776435 | 0.732616107363116 |
| COL1A2 | -0.23017515 | 0.243216461 | 0.723841961 | -0.95401711 | 0.24321381043434 | 0.681683487405013 | 0.857696396678569 |
| COL3A1 | -0.444225403 | 0.02686996 | 0.624430524 | -1.068655927 | 0.536047919441832 | 1.37276528727214 | 0.65410858939425 |
| COL5A1 | -0.057703142 | 0.729111771 | 0.513474788 | -0.57117793 | 0.138521959227914 | 0.508005561934296 | 0.90385463577394 |
| COL5A2 | -0.659026875 | 0.000000968091 | -0.073661201 | -0.585365674 | 0.26047917278667 | 0.977319484874373 | 0.775351760631994 |
| POSTN | -0.317203325 | 0.235530139 | 0.40483812 | -0.722041445 | 0.870634002665627 | 1.21660049468651 | 0.701636188252304 |
| DCN | -0.636260516 | 0.00000366783 | -0.498366764 | -0.137893752 | -0.395486562344503 | -3.36195908618099 | 0.110318428525652 |
| LUM | 1.550729239 | 2.21498E-17 | 2.313713169 | -0.762983929 | -0.0529731392227527 | -0.306713795213554 | 0.946268971364316 |
| FMOD | 0.036430547 | 0.88006118 | 0.968607185 | -0.932176638 | 0.0790347175098296 | 0.270019384165232 | 0.952757541182668 |
| PRELP | -1.03410179 | 2.67868E-09 | -0.57889905 | -0.45520274 | -0.468592798959466 | -3.31221922828645 | 0.118605494511526 |
| TNC | -1.411777528 | 0.000230853 | 0.524615514 | -1.936393041 | 1.04362025744164 | 1.61899841876831 | 0.572733865989098 |
| FN1 | -1.371663474 | 2.04346E-09 | -0.1411161 | -1.230547374 | 0.354768710541955 | 0.925730900760816 | 0.788686781085797 |
| SPARC | -0.443110265 | 0.00000619013 | -0.128915313 | -0.314194952 | 0.187347625841705 | 0.896437865934222 | 0.796465208759779 |
| BGN | -0.205472519 | 0.187743826 | 0.499728232 | -0.705200751 | 0.233057118086116 | 0.76198076987694 | 0.836236695336265 |
| P4HA1 | -0.598219912 | 1.18189E-10 | -0.316335401 | -0.281884511 | 0.272567315543218 | 3.82845081400639 | 0.0604412670855328 |
| P4HA2 | -0.404653352 | 0.0000060594 | -0.233914346 | -0.170739006 | 0.0829500914961079 | 0.871326526274315 | 0.803677205073996 |
| P4HA3 | | | | | 0.350791764783905 | 0.501967848693751 | 0.905456700884171 |
| LOX | -0.750260292 | 0.0000922292 | -0.345892465 | -0.404367827 | 0.029892688352058 | 0.0742359133777539 | 0.988093742136201 |
| LOXL1 | -0.285730299 | 0.122235729 | 0.391211524 | -0.676941822 | 0.126754178869029 | 0.487462580669007 | 0.907888975962487 |
| LOXL2 | -0.065375575 | 0.718742988 | 0.796492885 | -0.86186846 | 0.477979642179744 | 1.57939813208543 | 0.584118841442391 |
| TIMP1 | -1.262256828 | 3.75838E-15 | -0.603101167 | -0.659155661 | -0.117481737164732 | -0.301042253918109 | 0.947671023517074 |
| TIMP2 | 0.385367124 | 0.0000247571 | 0.470127092 | -0.084759969 | -0.0629271980634232 | -0.836372210280948 | 0.815322029998871 |
| TIMP3 | -1.004511306 | 1.52899E-27 | -1.343586424 | 0.339075118 | -0.346210001574814 | -2.85913134940228 | 0.197923152811465 |
| MMP2 | -0.62383416 | 0.000000748883 | 0.088289203 | -0.712123362 | -0.332697771487542 | -2.69937172700941 | 0.236817889261543 |
| MMP9 | | | | | 1.1781856650571 | 1.8286313207242 | 0.503658463516401 |
| MMP14 | -0.866110143 | 4.12943E-24 | -0.151867216 | -0.714242927 | -0.124395600332622 | -0.953743907996435 | 0.780940055683318 |
| CTGF | | | | | 0.313383084616929 | 0.806483276184319 | 0.825527360277198 |
| SVEP1 | -0.384319895 | 0.033593557 | 0.090013139 | -0.474333034 | 0.0916645052262768 | 0.554258620723117 | 0.890576273191388 |
| MFAP4 | 1.19551426 | 1.04278E-16 | 1.217889588 | -0.022375328 | -0.0959130445448451 | -0.572879850656009 | 0.887199500300693 |

| gene | sc_dominant_celltype_CtrlPct | sc_pctExpr_Ctrl_dom | sc_pctExpr_HFpEF_dom | sc_AvgExpr_Ctrl_dom | sc_AvgExpr_HFpEF_dom | sc_dominant_celltype_HFpEFPct |
|---|---|---|---|---|---|---|
| COL1A1 | Fibroblast | 0.424 | 0.492 | 0.548 | 0.629 | Fibroblast |
| COL1A2 | Fibroblast | 0.761 | 0.844 | 1.285 | 1.444 | Fibroblast |
| COL3A1 | Endocardial | 0.708 | 0.728 | 0.974 | 1.165 | Fibroblast |
| COL5A1 | Fibroblast | 0.778 | 0.82 | 1.3 | 1.366 | Fibroblast |
| COL5A2 | Fibroblast | 0.808 | 0.884 | 1.567 | 1.673 | Fibroblast |
| POSTN | Endocardial | 0.904 | 0.938 | 2.169 | 2.473 | Endocardial |
| DCN | Fibroblast | 0.981 | 0.964 | 2.892 | 2.492 | Fibroblast |
| LUM | Fibroblast | 0.181 | 0.506 | 0.193 | 0.674 | Fibroblast |
| FMOD | Fibroblast | 0.056 | 0.03 | 0.05 | 0.031 | Fibroblast |
| PRELP | Fibroblast | 0.604 | 0.373 | 0.813 | 0.427 | Fibroblast |
| TNC | Fibroblast | 0.1 | 0.066 | 0.166 | 0.091 | Fibroblast |
| FN1 | Endocardial | 0.762 | 0.55 | 1.198 | 0.819 | Fibroblast |
| SPARC | Pericyte | 0.869 | 0.895 | 1.731 | 1.873 | Pericyte |
| BGN | Pericyte | 0.305 | 0.306 | 0.4 | 0.427 | Pericyte |
| P4HA1 | Cardiomyocyte | 0.83 | 0.832 | 1.042 | 0.914 | Cardiomyocyte |
| P4HA2 | Cardiomyocyte | 0.247 | 0.268 | 0.153 | 0.15 | Cardiomyocyte |
| P4HA3 | Cardiomyocyte | 0.281 | 0.301 | 0.189 | 0.186 | Cardiomyocyte |
| LOX | Fibroblast | 0.075 | 0.054 | 0.068 | 0.055 | Fibroblast |
| LOXL1 | Cardiomyocyte | 0.216 | 0.158 | 0.143 | 0.091 | Fibroblast |
| LOXL2 | Endocardial | 0.304 | 0.257 | 0.333 | 0.296 | Endocardial |
| TIMP1 | Endocardial | 0.32 | 0.131 | 0.329 | 0.144 | Endocardial |
| TIMP2 | Macrophage | 0.572 | 0.523 | 0.846 | 0.824 | Fibroblast |
| TIMP3 | Endothelial1 | 0.886 | 0.611 | 2.235 | 1.134 | Pericyte |
| MMP2 | Fibroblast | 0.543 | 0.371 | 0.672 | 0.435 | Cardiomyocyte |
| MMP9 | | | | | | |
| MMP14 | Fibroblast | 0.208 | 0.131 | 0.216 | 0.139 | Fibroblast |
| CTGF | | | | | | |
| SVEP1 | Fibroblast | 0.707 | 0.725 | 1.337 | 1.394 | Fibroblast |
| MFAP4 | Fibroblast | 0.05 | 0.123 | 0.042 | 0.129 | Fibroblast |

| gene | sc_logFC_dominant | sc_adjP_dominant | sc_logFC_fibroblast | sc_adjP_fibroblast | sc_logFC_pseudobulk | sc_adjP_pseudobulk |
|---|---|---|---|---|---|---|
| COL1A1 | 0.176 | 0.3907 | 0.176 | 0.3907 | -0.004 | 0.9891 |
| COL1A2 | 0.159 | 0.2868 | 0.159 | 0.2868 | -0.11 | 0.6708 |
| COL3A1 | 0.385 | 0.2637 | 0.145 | 0.5052 | 0.136 | 0.6306 |
| COL5A1 | 0.103 | 0.3731 | 0.103 | 0.3731 | -0.079 | 0.7296 |
| COL5A2 | -0.061 | 0.6673 | -0.061 | 0.6673 | -0.145 | 0.4869 |
| POSTN | 0.325 | 0.5998 | 1.28 | 0.1151 | 1.716 | 0.01325 |
| DCN | -0.682 | 0.00000006939 | -0.682 | 0.00000006939 | -0.925 | 0.00002577 |
| LUM | 2.141 | 0.00001242 | 2.141 | 0.00001242 | 1.988 | 0.000333 |
| FMOD | -0.497 | 0.1431 | -0.497 | 0.1431 | -0.519 | 0.1143 |
| PRELP | -1.265 | 0.00000004308 | -1.265 | 0.00000004308 | -1.451 | 0.000000006965 |
| TNC | 0.202 | 0.7928 | 0.202 | 0.7928 | 0.155 | 0.8296 |
| FN1 | -0.288 | 0.6693 | -0.328 | 0.4741 | -0.487 | 0.2632 |
| SPARC | 0.099 | 0.2897 | -0.164 | 0.515 | -0.33 | 0.08599 |
| BGN | 0.057 | 0.7512 | 0.529 | 0.2667 | 0.216 | 0.4949 |
| P4HA1 | -0.421 | 0.00169 | 0.442 | 0.00185 | -0.319 | 0.006712 |
| P4HA2 | 0.013 | 0.933 | 0.206 | 0.1876 | 0.027 | 0.8221 |
| P4HA3 | -0.088 | 0.3177 | -0.448 | 0.0004321 | -0.05 | 0.5899 |
| LOX | -0.245 | 0.3347 | -0.245 | 0.3347 | -0.389 | 0.2357 |
| LOXL1 | -0.495 | 0.06455 | 0.228 | 0.529 | -0.274 | 0.3487 |
| LOXL2 | -0.501 | 0.2565 | 0.427 | 0.07101 | 0.204 | 0.2363 |
| TIMP1 | -0.539 | 0.2119 | -0.934 | 0.0006104 | -0.988 | 0.001639 |
| TIMP2 | 0.006 | 0.9745 | 0.383 | 0.0001767 | 0.33 | 0.01182 |
| TIMP3 | -2.042 | 1.182E-12 | -0.827 | 0.00005551 | -1.103 | 1.992E-10 |
| MMP2 | -0.643 | 0.0000002385 | -0.643 | 0.0000002385 | -0.055 | 0.8617 |
| MMP9 | | | | | | |
| MMP14 | -0.794 | 0.0000009684 | -0.794 | 0.0000009684 | -0.639 | 0.0001609 |
| CTGF | | | | | | |
| SVEP1 | -0.198 | 0.376 | -0.198 | 0.376 | -0.364 | 0.2075 |
| MFAP4 | 1.656 | 0.000002382 | 1.656 | 0.000002382 | 1.538 | 0.0001227 |

| gene | dir_hahn | dir_meyer | dir_sc | n_missing | n_consistent_3way | all3_consistent | hahn_meyer_same | hahn_sig_padj<0.05 | meyer_sig_FDR<0.1 | sc_sig_adjP<0.05 | note |
|---|---|---|---|---|---|---|---|---|---|---|---|
| COL1A1 | -1 | 1 | 1 | 0 | 0 | FALSE | FALSE | FALSE | FALSE | FALSE | ok |
| COL1A2 | -1 | 1 | 1 | 0 | 0 | FALSE | FALSE | FALSE | FALSE | FALSE | ok |
| COL3A1 | -1 | 1 | 1 | 0 | 0 | FALSE | FALSE | TRUE | FALSE | FALSE | Dominant fibroblast versus endocardial percentages are similar; see numeric columns. |
| COL5A1 | -1 | 1 | 1 | 0 | 0 | FALSE | FALSE | FALSE | FALSE | FALSE | ok |
| COL5A2 | -1 | 1 | -1 | 0 | 0 | FALSE | FALSE | TRUE | FALSE | FALSE | ok |
| POSTN | -1 | 1 | 1 | 0 | 0 | FALSE | FALSE | FALSE | FALSE | FALSE | Dominant fibroblast versus endocardial percentages are similar; see numeric columns. |
| DCN | -1 | -1 | -1 | 0 | 1 | TRUE | TRUE | TRUE | FALSE | TRUE | ok |
| LUM | 1 | -1 | 1 | 0 | 0 | FALSE | FALSE | TRUE | FALSE | TRUE | ok |
| FMOD | 1 | 1 | -1 | 0 | 0 | FALSE | TRUE | FALSE | FALSE | FALSE | ok |
| PRELP | -1 | -1 | -1 | 0 | 1 | TRUE | TRUE | TRUE | FALSE | TRUE | ok |
| TNC | -1 | 1 | 1 | 0 | 0 | FALSE | FALSE | TRUE | FALSE | FALSE | ok |
| FN1 | -1 | 1 | -1 | 0 | 0 | FALSE | FALSE | TRUE | FALSE | FALSE | ok |
| SPARC | -1 | 1 | 1 | 0 | 0 | FALSE | FALSE | TRUE | FALSE | FALSE | ok |
| BGN | -1 | 1 | 1 | 0 | 0 | FALSE | FALSE | FALSE | FALSE | FALSE | ok |
| P4HA1 | -1 | 1 | -1 | 0 | 0 | FALSE | FALSE | TRUE | TRUE | TRUE | ok |
| P4HA2 | -1 | 1 | 1 | 0 | 0 | FALSE | FALSE | TRUE | FALSE | FALSE | ok |
| P4HA3 | | 1 | -1 | 1 | 0 | FALSE | | FALSE | FALSE | FALSE | absent_in_Hahn |
| LOX | -1 | 1 | -1 | 0 | 0 | FALSE | FALSE | TRUE | FALSE | FALSE | ok |
| LOXL1 | -1 | 1 | -1 | 0 | 0 | FALSE | FALSE | FALSE | FALSE | FALSE | ok |
| LOXL2 | -1 | 1 | -1 | 0 | 0 | FALSE | FALSE | FALSE | FALSE | FALSE | ok |
| TIMP1 | -1 | -1 | -1 | 0 | 1 | TRUE | TRUE | TRUE | FALSE | FALSE | ok |
| TIMP2 | 1 | -1 | 1 | 0 | 0 | FALSE | FALSE | TRUE | FALSE | FALSE | ok |
| TIMP3 | -1 | -1 | -1 | 0 | 1 | TRUE | TRUE | TRUE | FALSE | TRUE | ok |
| MMP2 | -1 | -1 | -1 | 0 | 1 | TRUE | TRUE | TRUE | FALSE | TRUE | ok |
| MMP9 | | 1 | | 2 | 0 | FALSE | | FALSE | FALSE | FALSE | absent_in_Hahn; absent_in_ST8_background |
| MMP14 | -1 | -1 | -1 | 0 | 1 | TRUE | TRUE | TRUE | FALSE | TRUE | ok |
| CTGF | | 1 | | 2 | 0 | FALSE | | FALSE | FALSE | FALSE | absent_in_Hahn; absent_in_ST8_background |
| SVEP1 | -1 | 1 | -1 | 0 | 0 | FALSE | FALSE | TRUE | FALSE | FALSE | ok |
| MFAP4 | 1 | -1 | 1 | 0 | 0 | FALSE | FALSE | TRUE | FALSE | TRUE | ok |

| gene | hahn_logFC | hahn_padj | meyer_logFC | meyer_FDR | direction | sig_hahn | sig_meyer | n_sig_bulk | sig_source | sc_logFC_pseudobulk | sc_adjP_pseudobulk | sc_same_direction | sc_sig_adjP_lt0.05 |
|---|---|---|---|---|---|---|---|---|---|---|---|---|---|
| GSN | -0.31414473 | 0.000806322 | -0.300608848920249 | 0.0298706247158336 | -1 | TRUE | TRUE | 2 | both | -0.518 | 0.005069 | TRUE | TRUE |
| SCAMP5 | 0.707878346 | 0.000245126 | 0.895817710479638 | 0.0312308532153465 | 1 | TRUE | TRUE | 2 | both | 0.592 | 0.00013 | TRUE | TRUE |
| PSMA7 | -0.178328399 | 0.000241637 | -0.208085771054314 | 0.0319745425806065 | -1 | TRUE | TRUE | 2 | both | -0.86 | 0.0001744 | TRUE | TRUE |
| RIPOR3 | -0.55448654 | 0.00000308789 | -0.450809969693107 | 0.0398036775093236 | -1 | TRUE | TRUE | 2 | both | -1.2 | 0.00000004758 | TRUE | TRUE |
| TSPAN9 | 0.706593389 | 1.81547E-14 | 0.326898226007883 | 0.0489263879299899 | 1 | TRUE | TRUE | 2 | both | 0.4 | 0.001344 | TRUE | TRUE |
| PMP22 | -0.250473271 | 0.000386867 | -0.22711755429558 | 0.0604412670855328 | -1 | TRUE | TRUE | 2 | both | -0.198 | 0.04973 | TRUE | TRUE |
| CTDSP2 | -0.27656308 | 0.0000555403 | -0.198230711072819 | 0.061151122706646 | -1 | TRUE | TRUE | 2 | both | 0.014 | 0.879 | FALSE | FALSE |
| TMA7 | 0.195450677 | 0.000998372 | 0.332835871624074 | 0.0621127315259202 | 1 | TRUE | TRUE | 2 | both | 0.158 | 0.5843 | TRUE | FALSE |
| RGL3 | -0.835117946 | 0.000000151246 | -0.581766511360965 | 0.0684064108869544 | -1 | TRUE | TRUE | 2 | both | -1.086 | 0.0000004133 | TRUE | TRUE |
| NMT2 | -0.195768517 | 0.000446816 | -0.287430377536709 | 0.0797387501274028 | -1 | TRUE | TRUE | 2 | both | 0.32 | 0.0007011 | FALSE | TRUE |
| CADPS2 | -0.857134373 | 5.83145E-10 | -0.423911420434836 | 0.0880244033948447 | -1 | TRUE | TRUE | 2 | both | 0.041 | 0.8139 | FALSE | FALSE |
| ADGRA3 | -0.128744483 | 0.030983401 | -0.234109482585941 | 0.0576268173963662 | -1 | TRUE | TRUE | 2 | both | -0.309 | 0.002721 | TRUE | TRUE |
| JAM3 | 0.179273534 | 0.017846459 | 0.403387652205488 | 0.0729757359375806 | 1 | TRUE | TRUE | 2 | both | 0.256 | 0.002705 | TRUE | TRUE |
| TCP11L1 | -0.323854214 | 0.000000511688 | -0.330579866411366 | 0.0931390712556714 | -1 | TRUE | TRUE | 2 | both | 0.003 | 0.978 | FALSE | FALSE |
| SCN2B | 0.919065272 | 3.46438E-15 | 0.445890950858673 | 0.0936347567506766 | 1 | TRUE | TRUE | 2 | both | 1.636 | 0.000000955 | TRUE | TRUE |
| EMC2 | 0.136033798 | 0.005639697 | 0.221884749210515 | 0.0916229481632867 | 1 | TRUE | TRUE | 2 | both | 0.119 | 0.01389 | TRUE | TRUE |
| KIF13A | 0.170822582 | 0.071867239 | 0.277490745001176 | 0.0319745425806065 | 1 | FALSE | TRUE | 1 | Meyer_only | 0.476 | 0.00001601 | TRUE | TRUE |
| CWF19L2 | -0.243209329 | 0.000146738 | -0.205707204700745 | 0.104828588335321 | -1 | TRUE | FALSE | 1 | Hahn_only | 0.026 | 0.5902 | FALSE | FALSE |
| KLF3 | -0.368150178 | 0.0000000144759 | -0.20304504890865 | 0.105769501101571 | -1 | TRUE | FALSE | 1 | Hahn_only | -0.047 | 0.7411 | TRUE | FALSE |
| SCARA5 | -0.972530509 | 0.000055934 | -1.48225776918752 | 0.108845440532825 | -1 | TRUE | FALSE | 1 | Hahn_only | -0.834 | 0.004346 | TRUE | TRUE |
| DCN | -0.636260516 | 0.00000366783 | -0.395486562344503 | 0.110318428525652 | -1 | TRUE | FALSE | 1 | Hahn_only | -0.925 | 0.00002577 | TRUE | TRUE |
| GAS5 | 0.178599273 | 0.081417454 | 0.799792048503382 | 0.0312308532153465 | 1 | FALSE | TRUE | 1 | Meyer_only | -0.303 | 0.001411 | FALSE | TRUE |
| MGAT1 | -0.32552174 | 1.35536E-11 | -0.176614993539749 | 0.112817197232936 | -1 | TRUE | FALSE | 1 | Hahn_only | -0.388 | 0.01699 | TRUE | TRUE |
| PRELP | -1.03410179 | 0.00000000267868 | -0.468592798959466 | 0.118605494511526 | -1 | TRUE | FALSE | 1 | Hahn_only | -1.451 | 0.000000006965 | TRUE | TRUE |
| SNHG1 | 0.253560182 | 0.016435326 | 0.8614027229227 | 0.105976603084466 | 1 | TRUE | FALSE | 1 | Hahn_only | -0.421 | 0.0006188 | FALSE | TRUE |
| PID1 | -0.98933658 | 1.33011E-12 | -0.336810270739602 | 0.123076320269284 | -1 | TRUE | FALSE | 1 | Hahn_only | -1.158 | 0.0000001353 | TRUE | TRUE |
| TNS2 | -0.335408901 | 0.00000653655 | -0.257110863756 | 0.123076320269284 | -1 | TRUE | FALSE | 1 | Hahn_only | -0.393 | 0.000001699 | TRUE | TRUE |
| SMPD4 | -0.19595672 | 0.0000139209 | -0.23451268088355 | 0.123675121175765 | -1 | TRUE | FALSE | 1 | Hahn_only | -0.132 | 0.08299 | TRUE | FALSE |
| NCDN | 0.364084706 | 0.00000105959 | 0.235757313539293 | 0.127556306739572 | 1 | TRUE | FALSE | 1 | Hahn_only | 0.511 | 0.01922 | TRUE | TRUE |
| GATA2 | -0.883332666 | 7.31328E-25 | -0.478681262509263 | 0.128070743035996 | -1 | TRUE | FALSE | 1 | Hahn_only | -0.238 | 0.3179 | TRUE | FALSE |
| ORC2 | 0.200090126 | 0.0000989226 | 0.177843994035782 | 0.138292358308749 | 1 | TRUE | FALSE | 1 | Hahn_only | 0.064 | 0.394 | TRUE | FALSE |
| PTGFRN | 0.235618738 | 0.07531239 | 0.457931108731451 | 0.0644594222007322 | 1 | FALSE | TRUE | 1 | Meyer_only | 0.03 | 0.863 | TRUE | FALSE |
| ALG12 | -0.170482254 | 0.003255814 | -0.257125008114167 | 0.138292358308749 | -1 | TRUE | FALSE | 1 | Hahn_only | 0.011 | 0.9293 | FALSE | FALSE |
| TTF2 | 0.419036559 | 0.0000418892 | 0.247974088551252 | 0.143422887769483 | 1 | TRUE | FALSE | 1 | Hahn_only | 0.056 | 0.6019 | TRUE | FALSE |
| SELL | 2.533919878 | 4.22567E-23 | 1.01187716362193 | 0.143769867836978 | 1 | TRUE | FALSE | 1 | Hahn_only | | | | FALSE |
| SREBF1 | -0.751682915 | 0.0000000500153 | -0.420751277995265 | 0.144705409482852 | -1 | TRUE | FALSE | 1 | Hahn_only | -0.703 | 0.0002953 | TRUE | TRUE |
| MTRNR2L12 | 0.644570175 | 0.001001523 | 0.919249963380753 | 0.144889178521665 | 1 | TRUE | FALSE | 1 | Hahn_only | -0.158 | 0.5363 | FALSE | FALSE |
| NEK1 | 0.189260131 | 0.001410087 | 0.162637278786509 | 0.144889178521665 | 1 | TRUE | FALSE | 1 | Hahn_only | 0.189 | 0.001515 | TRUE | TRUE |
| UST | -0.47005367 | 0.0000100456 | -0.453445416188745 | 0.146644688086753 | -1 | TRUE | FALSE | 1 | Hahn_only | -0.028 | 0.85 | TRUE | FALSE |
| LTBR | -0.466048266 | 0.0000000101259 | -0.343572937901866 | 0.150444281616543 | -1 | TRUE | FALSE | 1 | Hahn_only | -0.326 | 0.003839 | TRUE | TRUE |
| TMEM88 | -0.167562114 | 0.103335458 | -0.466307054866633 | 0.0499176835756121 | -1 | FALSE | TRUE | 1 | Meyer_only | -0.127 | 0.6267 | TRUE | FALSE |
| MZT1 | 0.285397857 | 0.00018723 | 0.366531652756526 | 0.155777873860535 | 1 | TRUE | FALSE | 1 | Hahn_only | 0.119 | 0.1917 | TRUE | FALSE |
| GMEB2 | -0.152320295 | 0.000604495 | -0.254653273662706 | 0.156411151960227 | -1 | TRUE | FALSE | 1 | Hahn_only | -0.193 | 0.006466 | TRUE | TRUE |
| BRD2 | -0.11064274 | 0.00315142 | -0.132588241137397 | 0.163046584898942 | -1 | TRUE | FALSE | 1 | Hahn_only | -0.132 | 0.01206 | TRUE | TRUE |
| ASXL1 | -0.271388831 | 0.0000000942866 | -0.1594591868023 | 0.166405767652686 | -1 | TRUE | FALSE | 1 | Hahn_only | -0.215 | 0.001034 | TRUE | TRUE |
| PODXL2 | 0.611787693 | 0.000000188579 | 0.592453505966954 | 0.166799573986114 | 1 | TRUE | FALSE | 1 | Hahn_only | 0.616 | 0.0005717 | TRUE | TRUE |
| MXI1 | -0.394791263 | 0.000000132808 | -0.166799375423151 | 0.167751941311666 | -1 | TRUE | FALSE | 1 | Hahn_only | 0.102 | 0.2747 | FALSE | FALSE |
| SNHG6 | -0.118126342 | 0.123311606 | -0.384586471937467 | 0.0469324360341884 | -1 | FALSE | TRUE | 1 | Meyer_only | -0.642 | 0.0003916 | TRUE | TRUE |
| IRS1 | -0.363681537 | 0.001937582 | -0.250053787482315 | 0.168491954487339 | -1 | TRUE | FALSE | 1 | Hahn_only | 0.075 | 0.5472 | FALSE | FALSE |
| CD302 | -0.243671848 | 0.020160153 | -0.211588818816969 | 0.150299464872526 | -1 | TRUE | FALSE | 1 | Hahn_only | -0.083 | 0.2669 | TRUE | FALSE |
| HDAC9 | 0.368572134 | 0.000281178 | 0.240913947307732 | 0.174995110628939 | 1 | TRUE | FALSE | 1 | Hahn_only | 0.318 | 0.04139 | TRUE | TRUE |
| EMP3 | -0.235846271 | 0.036034583 | -0.462459806242163 | 0.139741984332096 | -1 | TRUE | FALSE | 1 | Hahn_only | -0.187 | 0.4017 | TRUE | FALSE |
| FAM133B | -0.150469666 | 0.014471339 | -0.241401528295067 | 0.162274056678198 | -1 | TRUE | FALSE | 1 | Hahn_only | -0.163 | 0.002756 | TRUE | TRUE |
| PTH1R | -0.722948372 | 0.00000000202704 | -0.564856320481676 | 0.176816972873643 | -1 | TRUE | FALSE | 1 | Hahn_only | -0.835 | 0.00008629 | TRUE | TRUE |
| CLSTN2 | -0.599763861 | 0.01903806 | -0.492910156519428 | 0.158549504570159 | -1 | TRUE | FALSE | 1 | Hahn_only | -0.801 | 0.0005309 | TRUE | TRUE |
| SERPING1 | -0.662856889 | 0.00000000113616 | -0.412969477507366 | 0.177672996550834 | -1 | TRUE | FALSE | 1 | Hahn_only | -0.808 | 0.0000129 | TRUE | TRUE |

| gene | hahn_logFC | hahn_padj | meyer_logFC | meyer_FDR | direction | sig_hahn | sig_meyer | n_sig_bulk | sig_source | sc_logFC_pseudobulk | sc_adjP_pseudobulk | sc_same_direction | sc_sig_adjP_lt0.05 |
|---|---|---|---|---|---|---|---|---|---|---|---|---|---|
| SEMA5A | 0.264433083 | 0.015276504 | 0.267523869662545 | 0.162755047189279 | 1 | TRUE | FALSE | 1 | Hahn_only | 0.639 | 0.0000407 | TRUE | TRUE |
| GAPDHP1 | 0.243884663 | 0.128676719 | 0.853979365001777 | 0.0501304853183833 | 1 | FALSE | TRUE | 1 | Meyer_only | | | | FALSE |
| GAS1 | -0.375913783 | 0.014745176 | -0.757612707904548 | 0.166799573986114 | -1 | TRUE | FALSE | 1 | Hahn_only | -1.467 | 0.0001384 | TRUE | TRUE |
| ATPAF1 | 0.178223603 | 0.001137448 | 0.160000242822648 | 0.182744661359917 | 1 | TRUE | FALSE | 1 | Hahn_only | -0.004 | 0.9651 | FALSE | FALSE |
| TLE2 | -0.136657299 | 0.021125403 | -0.206523132420106 | 0.166799573986114 | -1 | TRUE | FALSE | 1 | Hahn_only | -0.331 | 0.002242 | TRUE | TRUE |
| PYCR2 | 0.126219594 | 0.022720414 | 0.279794659917166 | 0.16682986654789 | 1 | TRUE | FALSE | 1 | Hahn_only | -0.734 | 0.00244 | FALSE | TRUE |
| LPP-AS2 | 0.405626595 | 0.001760158 | 0.235976298857649 | 0.189458099660044 | 1 | TRUE | FALSE | 1 | Hahn_only | | | | FALSE |
| TIMP3 | -1.004511306 | 1.52899E-27 | -0.346210001574814 | 0.197923152811465 | -1 | TRUE | FALSE | 1 | Hahn_only | -1.103 | 1.992E-10 | TRUE | TRUE |
| BRPF3 | -0.560498824 | 8.57776E-20 | -0.153012602813363 | 0.198533888743938 | -1 | TRUE | FALSE | 1 | Hahn_only | 0.126 | 0.1608 | FALSE | FALSE |
| ARHGAP21 | -0.134785088 | 0.036388642 | -0.128664368833859 | 0.163481354464426 | -1 | TRUE | FALSE | 1 | Hahn_only | 0.341 | 0.0003691 | FALSE | TRUE |
| LINC00294 | -0.117096991 | 0.106652875 | -0.471307218491624 | 0.0969045074945631 | -1 | FALSE | TRUE | 1 | Meyer_only | | | | FALSE |
| AP003068.2 | -0.349291444 | 0.036031834 | -0.582238257335928 | 0.167578988308896 | -1 | TRUE | FALSE | 1 | Hahn_only | 0.262 | 0.1641 | FALSE | FALSE |
| ODC1 | 0.324334877 | 0.000082752 | 0.233076279412071 | 0.206407973376181 | 1 | TRUE | FALSE | 1 | Hahn_only | 0.35 | 0.1912 | TRUE | FALSE |
| SFXN5 | 0.32789252 | 0.00000535883 | 0.263306006468977 | 0.207240691045058 | 1 | TRUE | FALSE | 1 | Hahn_only | 0.091 | 0.2799 | TRUE | FALSE |
| PHC2 | -0.432802132 | 2.83906E-13 | -0.175331265997995 | 0.2099144254909 | -1 | TRUE | FALSE | 1 | Hahn_only | -0.451 | 0.00005246 | TRUE | TRUE |
| KLF4 | -1.513359258 | 5.13713E-23 | -0.704804883288776 | 0.212467761429589 | -1 | TRUE | FALSE | 1 | Hahn_only | -0.559 | 0.04867 | TRUE | TRUE |
| GIMAP5 | 0.548952107 | 0.000522572 | 0.344440853347068 | 0.212467761429589 | 1 | TRUE | FALSE | 1 | Hahn_only | 0.342 | 0.06386 | TRUE | FALSE |
| CPAMD8 | -1.385589673 | 1.20531E-21 | -0.46429780328967 | 0.215388461284314 | -1 | TRUE | FALSE | 1 | Hahn_only | -1.121 | 0.00001434 | TRUE | TRUE |
| GFRA1 | -0.481017341 | 0.031688679 | -0.762107151765666 | 0.185014776326405 | -1 | TRUE | FALSE | 1 | Hahn_only | -0.45 | 0.2071 | TRUE | FALSE |
| AC079834.2 | 0.879556545 | 0.000038875 | 0.832092203464403 | 0.224414393437202 | 1 | TRUE | FALSE | 1 | Hahn_only | | | | FALSE |
| GPSM2 | -0.603795681 | 0.000283283 | -0.5105930137215 | 0.224520279361698 | -1 | TRUE | FALSE | 1 | Hahn_only | -0.417 | 0.00000002691 | TRUE | TRUE |
| THAP6 | 0.212295443 | 0.0000296168 | 0.19325566776936 | 0.226578108173765 | 1 | TRUE | FALSE | 1 | Hahn_only | -0.037 | 0.6488 | FALSE | FALSE |
| GPRC5A | -1.796390641 | 2.78994E-10 | -1.24446706637617 | 0.227430870071467 | -1 | TRUE | FALSE | 1 | Hahn_only | -1.471 | 0.00001584 | TRUE | TRUE |
| GPCPD1 | 0.450656978 | 0.000000105378 | 0.210178111315015 | 0.229127021167455 | 1 | TRUE | FALSE | 1 | Hahn_only | 0.112 | 0.278 | TRUE | FALSE |
| SNX30 | -0.193516094 | 0.00946462 | -0.216715339934458 | 0.221729154351387 | -1 | TRUE | FALSE | 1 | Hahn_only | 0.159 | 0.05587 | FALSE | FALSE |
| CCDC125 | 0.564003112 | 1.93867E-10 | 0.267684548082547 | 0.23253835085686 | 1 | TRUE | FALSE | 1 | Hahn_only | 0.422 | 0.000000758 | TRUE | TRUE |
| PEPD | -0.252711005 | 0.0000293883 | -0.253021145922869 | 0.232936832313759 | -1 | TRUE | FALSE | 1 | Hahn_only | -0.197 | 0.02444 | TRUE | TRUE |
| PDLIM2 | 0.636355218 | 4.99593E-12 | 0.495698376658514 | 0.234739783030758 | 1 | TRUE | FALSE | 1 | Hahn_only | 0.814 | 0.002665 | TRUE | TRUE |
| TBC1D2 | -0.313294802 | 0.001704464 | -0.503409337299351 | 0.234773152197786 | -1 | TRUE | FALSE | 1 | Hahn_only | -0.289 | 0.001508 | TRUE | TRUE |
| MMP2 | -0.62383416 | 0.000000748883 | -0.332697771487542 | 0.236817889261543 | -1 | TRUE | FALSE | 1 | Hahn_only | -0.055 | 0.8617 | TRUE | FALSE |
| PROCR | -0.665826 | 0.0000000113441 | -0.607578490777591 | 0.238010728390725 | -1 | TRUE | FALSE | 1 | Hahn_only | -0.139 | 0.1363 | TRUE | FALSE |
| VRK1 | 0.185413654 | 0.001385351 | 0.353669941224925 | 0.236817889261543 | 1 | TRUE | FALSE | 1 | Hahn_only | 0.186 | 0.01611 | TRUE | TRUE |
| NEGR1 | -0.547511259 | 0.000632587 | -0.284813523739926 | 0.237672871223909 | -1 | TRUE | FALSE | 1 | Hahn_only | -0.805 | 0.0003641 | TRUE | TRUE |
| RELA | -0.18698241 | 0.0000109678 | -0.157518245269625 | 0.240649329915276 | -1 | TRUE | FALSE | 1 | Hahn_only | 0.072 | 0.6617 | FALSE | FALSE |
| ZNF436 | 0.543331704 | 1.73567E-13 | 0.253869799926774 | 0.245340976714406 | 1 | TRUE | FALSE | 1 | Hahn_only | 0.405 | 0.01639 | TRUE | TRUE |
| WASF2 | -0.36086238 | 4.07893E-16 | -0.146355545429394 | 0.24915609817112 | -1 | TRUE | FALSE | 1 | Hahn_only | -0.14 | 0.01836 | TRUE | TRUE |
| EEF1B2 | -0.15055673 | 0.0029672 | -0.183772984721625 | 0.246555930265292 | -1 | TRUE | FALSE | 1 | Hahn_only | -1.255 | 0.001727 | TRUE | TRUE |
| ANP32E | 0.168187728 | 0.010266378 | 0.1942060066527 | 0.239764224331697 | 1 | TRUE | FALSE | 1 | Hahn_only | -0.008 | 0.9496 | FALSE | FALSE |
| TBCA | 0.351259515 | 3.55667E-14 | 0.178412638713889 | 0.252114840273442 | 1 | TRUE | FALSE | 1 | Hahn_only | -0.155 | 0.003967 | FALSE | TRUE |
| JUND | -0.260254645 | 0.04483951 | -0.300345546258712 | 0.211625529791406 | -1 | TRUE | FALSE | 1 | Hahn_only | -0.684 | 0.03248 | TRUE | TRUE |
| ARL4D | -0.433711898 | 0.000264658 | -0.907875734846819 | 0.257617106761692 | -1 | TRUE | FALSE | 1 | Hahn_only | -0.948 | 0.005145 | TRUE | TRUE |
| ELF2 | -0.173060197 | 0.000745065 | -0.143125772345239 | 0.2584752604118 | -1 | TRUE | FALSE | 1 | Hahn_only | -0.443 | 0.00000002859 | TRUE | TRUE |
| PLEKHA8P1 | 0.473053305 | 0.000161956 | 0.625724895131836 | 0.262727080351602 | 1 | TRUE | FALSE | 1 | Hahn_only | | | | FALSE |
| NLRX1 | 0.341936782 | 0.0000000392511 | 0.16961500291252 | 0.263862623002565 | 1 | TRUE | FALSE | 1 | Hahn_only | 0.224 | 0.0103 | TRUE | TRUE |
| ZCCHC17 | 0.266212716 | 0.00000203217 | 0.160853846419491 | 0.265182732505524 | 1 | TRUE | FALSE | 1 | Hahn_only | -0.159 | 0.3078 | FALSE | FALSE |
| GRK5 | -0.540372947 | 0.000000161022 | -0.240946452421971 | 0.265195239460816 | -1 | TRUE | FALSE | 1 | Hahn_only | -0.338 | 0.05504 | TRUE | FALSE |
| PALM | -0.197319317 | 0.035740569 | -0.278872349031166 | 0.229654583989161 | -1 | TRUE | FALSE | 1 | Hahn_only | -0.214 | 0.2022 | TRUE | FALSE |
| RPS6KL1 | 0.272622332 | 0.002986454 | 0.30769894203598 | 0.264088424219767 | 1 | TRUE | FALSE | 1 | Hahn_only | | | | FALSE |
| HMG20A | 0.093300249 | 0.037610484 | 0.164535279858253 | 0.234394453350404 | 1 | TRUE | FALSE | 1 | Hahn_only | 0 | 0.9944 | FALSE | FALSE |
| ZFP30 | 0.205103864 | 0.00144051 | 0.198185083079509 | 0.270994507857211 | 1 | TRUE | FALSE | 1 | Hahn_only | 0.081 | 0.2279 | TRUE | FALSE |
| TYRP1 | 0.213060645 | 0.037621484 | 0.411065792585184 | 0.238010728390725 | 1 | TRUE | FALSE | 1 | Hahn_only | 0.051 | 0.8465 | TRUE | FALSE |
| ZFP36L2 | -0.149474035 | 0.041791573 | -0.219775984107101 | 0.234260944265759 | -1 | TRUE | FALSE | 1 | Hahn_only | -0.542 | 0.0003578 | TRUE | TRUE |
| TTLL5 | -0.455971376 | 6.92698E-13 | -0.132897116748803 | 0.278133398202096 | -1 | TRUE | FALSE | 1 | Hahn_only | -0.026 | 0.7202 | TRUE | FALSE |
| TMEM242 | 0.26537435 | 0.0000241761 | 0.198220964338679 | 0.278677408784183 | 1 | TRUE | FALSE | 1 | Hahn_only | -0.175 | 0.009691 | FALSE | TRUE |
| PAFAH2 | 0.604228815 | 4.15609E-10 | 0.315732361332991 | 0.279781055714912 | 1 | TRUE | FALSE | 1 | Hahn_only | 0.562 | 0.00001341 | TRUE | TRUE |
| HIF3A | -0.475607817 | 0.00145233 | -0.26651070359793 | 0.279781055714912 | -1 | TRUE | FALSE | 1 | Hahn_only | -0.697 | 0.0004102 | TRUE | TRUE |

| gene | hahn_logFC | hahn_padj | meyer_logFC | meyer_FDR | direction | sig_hahn | sig_meyer | n_sig_bulk | sig_source | sc_logFC_pseudobulk | sc_adjP_pseudobulk | sc_same_direction | sc_sig_adjP_lt0.05 |
|---|---|---|---|---|---|---|---|---|---|---|---|---|---|
| CYYR1 | -0.508207323 | 5.14716E-13 | -0.248317168454529 | 0.281652898946134 | -1 | TRUE | FALSE | 1 | Hahn_only | 0.287 | 0.1767 | FALSE | FALSE |
| MUSK | -1.892931178 | 3.36686E-20 | -0.508515739408959 | 0.282003347533295 | -1 | TRUE | FALSE | 1 | Hahn_only | -1.069 | 0.00007335 | TRUE | TRUE |
| ACSM3 | -1.037102589 | 0.00000000765545 | -0.349770432235895 | 0.282605733787168 | -1 | TRUE | FALSE | 1 | Hahn_only | -1.398 | 0.00001777 | TRUE | TRUE |
| STAG1 | -0.46118588 | 2.71392E-17 | -0.135348846296774 | 0.282609986722274 | -1 | TRUE | FALSE | 1 | Hahn_only | -0.253 | 0.000603 | TRUE | TRUE |
| BAX | 0.106156928 | 0.186855966 | 0.775974474191012 | 0.0958662462817384 | 1 | FALSE | TRUE | 1 | Meyer_only | -0.144 | 0.1922 | FALSE | FALSE |
| FBRSL1 | -0.169995844 | 0.00262847 | -0.192091315856977 | 0.282003347533295 | -1 | TRUE | FALSE | 1 | Hahn_only | -0.253 | 0.003837 | TRUE | TRUE |
| RASSF7 | -0.254538622 | 0.026253061 | -1.07324982252166 | 0.258871378463202 | -1 | TRUE | FALSE | 1 | Hahn_only | | | | FALSE |
| CADPS | 0.801786035 | 5.89187E-12 | 0.290896478785923 | 0.286123564623125 | 1 | TRUE | FALSE | 1 | Hahn_only | 0.95 | 0.0001771 | TRUE | TRUE |
| MCRIP2 | -0.186483772 | 0.038337266 | -0.23894930668466 | 0.248380908228695 | -1 | TRUE | FALSE | 1 | Hahn_only | -0.405 | 0.02025 | TRUE | TRUE |
| ZNF385A | -0.412359133 | 0.0000310508 | -0.431186258857715 | 0.287573486197054 | -1 | TRUE | FALSE | 1 | Hahn_only | -0.685 | 0.0001525 | TRUE | TRUE |
| NUPR1 | -0.276777038 | 0.022462832 | -0.229394923911897 | 0.267001485163758 | -1 | TRUE | FALSE | 1 | Hahn_only | -0.667 | 0.000411 | TRUE | TRUE |
| TMEM167B | 0.205442731 | 0.00000451568 | 0.184394347960566 | 0.290486993747329 | 1 | TRUE | FALSE | 1 | Hahn_only | -0.139 | 0.272 | FALSE | FALSE |
| HSPB1 | 0.49156783 | 0.000108015 | 0.274735913684792 | 0.290486993747329 | 1 | TRUE | FALSE | 1 | Hahn_only | 1.313 | 0.05998 | TRUE | FALSE |
| C22orf46 | 0.194237649 | 0.024107592 | 0.203817454862024 | 0.267001485163758 | 1 | TRUE | FALSE | 1 | Hahn_only | | | | FALSE |
| MYO1F | 0.640583662 | 0.001295061 | 0.473308065554794 | 0.292183905765566 | 1 | TRUE | FALSE | 1 | Hahn_only | 0.111 | 0.5596 | TRUE | FALSE |
| PCDHGC3 | -0.40774722 | 0.00023788 | -0.157926364052132 | 0.293368091646457 | -1 | TRUE | FALSE | 1 | Hahn_only | | | | FALSE |
| GPR146 | -0.227449059 | 0.040163604 | -0.288046300675862 | 0.257961728491259 | -1 | TRUE | FALSE | 1 | Hahn_only | 0.106 | 0.5173 | FALSE | FALSE |
| RACK1 | -0.165035494 | 0.00074849 | -0.128877019199662 | 0.299973142994716 | -1 | TRUE | FALSE | 1 | Hahn_only | -0.867 | 0.0006982 | TRUE | TRUE |
| PRKACB | 0.143089435 | 0.014729416 | 0.183299652723419 | 0.290088423869684 | 1 | TRUE | FALSE | 1 | Hahn_only | 0.192 | 0.002755 | TRUE | TRUE |
| FRRS1L | 0.628761646 | 0.021059302 | 1.18150072317718 | 0.286110506179049 | 1 | TRUE | FALSE | 1 | Hahn_only | 1.377 | 0.0001123 | TRUE | TRUE |
| MORC3 | -0.199365732 | 0.000371731 | -0.108905008287503 | 0.307292876937153 | -1 | TRUE | FALSE | 1 | Hahn_only | 0.133 | 0.005082 | FALSE | TRUE |
| ANXA7 | 0.126729722 | 0.003219258 | 0.1071481374384 | 0.304537609445762 | 1 | TRUE | FALSE | 1 | Hahn_only | -0.066 | 0.3168 | FALSE | FALSE |
| TMTC2 | -0.581796999 | 0.00000000197809 | -0.302149291922658 | 0.30779788959795 | -1 | TRUE | FALSE | 1 | Hahn_only | 0.522 | 0.001916 | FALSE | TRUE |
| EHBP1 | -0.307299424 | 0.00000000510622 | -0.134541195063533 | 0.30779788959795 | -1 | TRUE | FALSE | 1 | Hahn_only | 0.305 | 0.004153 | FALSE | TRUE |
| SYNE3 | -0.351792592 | 0.000387163 | -0.223013473062799 | 0.307924358568257 | -1 | TRUE | FALSE | 1 | Hahn_only | -0.319 | 0.03471 | TRUE | TRUE |
| AIFM2 | -0.311199973 | 0.00000126498 | -0.16383870309628 | 0.309240915306584 | -1 | TRUE | FALSE | 1 | Hahn_only | -0.647 | 0.00001108 | TRUE | TRUE |
| STAT6 | -0.226589667 | 0.001062799 | -0.214856870112185 | 0.30926715227578 | -1 | TRUE | FALSE | 1 | Hahn_only | -0.274 | 0.002741 | TRUE | TRUE |
| ZFP92 | -0.599376091 | 0.000000698051 | -0.527759910589509 | 0.310427907146077 | -1 | TRUE | FALSE | 1 | Hahn_only | | | | FALSE |
| HSD17B12 | 0.187713408 | 0.023063123 | 0.187062916808083 | 0.290486993747329 | 1 | TRUE | FALSE | 1 | Hahn_only | 0.075 | 0.6011 | TRUE | FALSE |
| MAN1A1 | -0.823712989 | 8.78161E-15 | -0.301780677432003 | 0.314697063626467 | -1 | TRUE | FALSE | 1 | Hahn_only | -0.706 | 0.00000008411 | TRUE | TRUE |
| SPRY2 | -0.165317988 | 0.005472131 | -0.197709799726715 | 0.310427907146077 | -1 | TRUE | FALSE | 1 | Hahn_only | 0.127 | 0.4902 | FALSE | FALSE |
| MDFIC | 0.222156968 | 0.034481909 | 0.246084184180512 | 0.28199055114792 | 1 | TRUE | FALSE | 1 | Hahn_only | 0.542 | 0.00159 | TRUE | TRUE |
| TM2D3 | -0.200624465 | 0.00000970448 | -0.175042981033569 | 0.317474017601219 | -1 | TRUE | FALSE | 1 | Hahn_only | -0.323 | 0.0004274 | TRUE | TRUE |
| MYOCD | 0.223222042 | 0.027036898 | 0.311083210653665 | 0.290486993747329 | 1 | TRUE | FALSE | 1 | Hahn_only | 0.479 | 0.01361 | TRUE | TRUE |
| DCLK1 | -0.568548624 | 0.000043169 | -0.346593320142066 | 0.319301358375687 | -1 | TRUE | FALSE | 1 | Hahn_only | -0.368 | 0.07343 | TRUE | FALSE |
| LSS | -0.531383571 | 7.39184E-11 | -0.171812907852015 | 0.320659267806555 | -1 | TRUE | FALSE | 1 | Hahn_only | -0.475 | 0.00005799 | TRUE | TRUE |
| VASN | -0.413654221 | 0.000554634 | -0.350399777508746 | 0.320659267806555 | -1 | TRUE | FALSE | 1 | Hahn_only | -0.473 | 0.00273 | TRUE | TRUE |
| KLF10 | -0.930655671 | 1.45351E-11 | -0.309229692543139 | 0.321414300130783 | -1 | TRUE | FALSE | 1 | Hahn_only | -0.714 | 0.003404 | TRUE | TRUE |
| EGFR | -0.509763621 | 0.000150901 | -0.386822452094145 | 0.324074755295 | -1 | TRUE | FALSE | 1 | Hahn_only | -0.374 | 0.01491 | TRUE | TRUE |
| UNC119 | 0.324074656 | 0.000000157284 | 0.245994421245581 | 0.324382967995018 | 1 | TRUE | FALSE | 1 | Hahn_only | | | | FALSE |
| JAML | 0.97593696 | 0.0000120352 | 0.519729736157272 | 0.330608822509733 | 1 | TRUE | FALSE | 1 | Hahn_only | 0.247 | 0.4353 | TRUE | FALSE |
| BEX4 | 0.504890181 | 1.1058E-10 | 0.231101389820058 | 0.331555543659629 | 1 | TRUE | FALSE | 1 | Hahn_only | -0.034 | 0.8711 | FALSE | FALSE |
| CLTCL1 | 0.240725182 | 0.02765486 | 0.238435004225767 | 0.304537609445762 | 1 | TRUE | FALSE | 1 | Hahn_only | 0.038 | 0.7765 | TRUE | FALSE |
| SDSL | 1.115132257 | 3.62289E-17 | 0.540865347910706 | 0.332799996107355 | 1 | TRUE | FALSE | 1 | Hahn_only | 0.922 | 0.00007986 | TRUE | TRUE |
| TTC30A | 0.276873403 | 0.002287114 | 0.299558602945249 | 0.330612125994915 | 1 | TRUE | FALSE | 1 | Hahn_only | | | | FALSE |
| KDM1A | -0.159193134 | 0.000000306421 | -0.113802141343547 | 0.333473219448166 | -1 | TRUE | FALSE | 1 | Hahn_only | -0.118 | 0.01947 | TRUE | TRUE |
| AUP1 | -0.191291861 | 0.000326627 | -0.158570371789953 | 0.334021859326486 | -1 | TRUE | FALSE | 1 | Hahn_only | -0.411 | 0.006707 | TRUE | TRUE |
| SCAF11 | 0.058479938 | 0.282648881 | 0.143145256400604 | 0.0531680131535842 | 1 | FALSE | TRUE | 1 | Meyer_only | 0.1 | 0.04188 | TRUE | TRUE |
| EPS8 | -0.773644054 | 2.89342E-26 | -0.206028145422869 | 0.337102768096052 | -1 | TRUE | FALSE | 1 | Hahn_only | -0.618 | 0.0004921 | TRUE | TRUE |
| SOX18 | -0.388968942 | 0.005381358 | -0.310569509344687 | 0.331819769933508 | -1 | TRUE | FALSE | 1 | Hahn_only | -0.775 | 0.001916 | TRUE | TRUE |
| ARHGEF37 | -0.273117956 | 0.0000147674 | -0.175532543862396 | 0.33731636707739 | -1 | TRUE | FALSE | 1 | Hahn_only | 0.362 | 0.0001696 | FALSE | TRUE |
| SORL1 | 0.988684215 | 0.0000210759 | 0.237425821329402 | 0.337374045313196 | 1 | TRUE | FALSE | 1 | Hahn_only | 0.609 | 0.002939 | TRUE | TRUE |
| RPS2 | -0.250911847 | 0.000811284 | -0.20756816908564 | 0.337102768096052 | -1 | TRUE | FALSE | 1 | Hahn_only | | | | FALSE |
| EBF2 | -0.193048898 | 0.034830667 | -0.218701633805604 | 0.303091020828556 | -1 | TRUE | FALSE | 1 | Hahn_only | 0.19 | 0.273 | FALSE | FALSE |
| EXT1 | 0.263129809 | 0.006613368 | 0.202220211879453 | 0.332648863246041 | 1 | TRUE | FALSE | 1 | Hahn_only | 0.563 | 0.00007146 | TRUE | TRUE |
| APOA1 | 0.923858958 | 0.005829279 | 0.979866424489789 | 0.334021859326486 | 1 | TRUE | FALSE | 1 | Hahn_only | | | | FALSE |

| gene | hahn_logFC | hahn_padj | meyer_logFC | meyer_FDR | direction | sig_hahn | sig_meyer | n_sig_bulk | sig_source | sc_logFC_pseudobulk | sc_adjP_pseudobulk | sc_same_direction | sc_sig_adjP_lt0.05 |
|---|---|---|---|---|---|---|---|---|---|---|---|---|---|
| SPATA6 | -0.182275466 | 0.049989539 | -0.239515120110212 | 0.290486993747329 | -1 | TRUE | FALSE | 1 | Hahn_only | -0.141 | 0.2637 | TRUE | FALSE |
| LRRC49 | 0.275170893 | 0.009499908 | 0.252015302812111 | 0.331170371690567 | 1 | TRUE | FALSE | 1 | Hahn_only | 0.197 | 0.1589 | TRUE | FALSE |
| CLCN7 | -0.227551661 | 0.000020736 | -0.135460415337021 | 0.341169946000718 | -1 | TRUE | FALSE | 1 | Hahn_only | -0.26 | 0.0005522 | TRUE | TRUE |
| DYNLL2 | 0.130091933 | 0.010738997 | 0.136249945358357 | 0.331360920323277 | 1 | TRUE | FALSE | 1 | Hahn_only | 0.237 | 0.2427 | TRUE | FALSE |
| CCDC113 | 0.632003809 | 0.0000000519838 | 0.257408065542239 | 0.342498477923985 | 1 | TRUE | FALSE | 1 | Hahn_only | 0.118 | 0.5116 | TRUE | FALSE |
| MMP25-AS1 | 1.11262585 | 3.11302E-11 | 0.278444951740893 | 0.343335891847076 | 1 | TRUE | FALSE | 1 | Hahn_only | 0.55 | 0.000004049 | TRUE | TRUE |
| LINC01184 | 0.135239016 | 0.010425019 | 0.206626145345119 | 0.333074211720508 | 1 | TRUE | FALSE | 1 | Hahn_only | -0.006 | 0.9311 | FALSE | FALSE |
| AXL | -0.828913284 | 1.16258E-14 | -0.281975064964884 | 0.343823596020308 | -1 | TRUE | FALSE | 1 | Hahn_only | -0.654 | 0.0002814 | TRUE | TRUE |
| CDC42EP2 | -0.653907333 | 0.000000054723 | -0.34271085762558 | 0.343823596020308 | -1 | TRUE | FALSE | 1 | Hahn_only | -0.588 | 0.003032 | TRUE | TRUE |
| RGS2 | 0.680659852 | 0.0000209489 | 0.487723285447106 | 0.344250442996739 | 1 | TRUE | FALSE | 1 | Hahn_only | 0.116 | 0.8262 | TRUE | FALSE |
| PGBD4 | 0.255478231 | 0.00330032 | 0.416930443971686 | 0.342498477923985 | 1 | TRUE | FALSE | 1 | Hahn_only | 0.275 | 0.2137 | TRUE | FALSE |
| LINC02334 | -1.147621617 | 0.0000194045 | -0.337417629610563 | 0.346620275087665 | -1 | TRUE | FALSE | 1 | Hahn_only | -0.686 | 0.008419 | TRUE | TRUE |
| CNTLN | -0.333196865 | 0.000223576 | -0.174398766005725 | 0.347666349723818 | -1 | TRUE | FALSE | 1 | Hahn_only | 0.288 | 0.00635 | FALSE | TRUE |
| AC012574.2 | -0.632621464 | 0.004457077 | -0.959456146061627 | 0.344250442996739 | -1 | TRUE | FALSE | 1 | Hahn_only | 0.959 | 0.03999 | FALSE | TRUE |
| ILF3 | -0.153202596 | 0.00000848939 | -0.0825773433127466 | 0.349129585366441 | -1 | TRUE | FALSE | 1 | Hahn_only | -0.296 | 0.00000856 | TRUE | TRUE |
| DDO | 0.209565143 | 0.005083774 | 0.235150134342722 | 0.344250442996739 | 1 | TRUE | FALSE | 1 | Hahn_only | 0.082 | 0.7127 | TRUE | FALSE |
| WDR19 | -0.264049267 | 0.005610995 | -0.237506746849935 | 0.34487303735757 | -1 | TRUE | FALSE | 1 | Hahn_only | -0.253 | 0.004484 | TRUE | TRUE |
| CAMK2B | 0.170712557 | 0.013371197 | 0.150693743307666 | 0.337374045313196 | 1 | TRUE | FALSE | 1 | Hahn_only | -0.162 | 0.4254 | FALSE | FALSE |
| PTCH1 | -0.264830379 | 0.006713966 | -0.275326342150153 | 0.344250442996739 | -1 | TRUE | FALSE | 1 | Hahn_only | 0.318 | 0.001448 | FALSE | TRUE |
| CCDC168 | 0.631351644 | 0.0092074 | 0.495154775827231 | 0.343224393968422 | 1 | TRUE | FALSE | 1 | Hahn_only | 0.441 | 0.1153 | TRUE | FALSE |
| SLC9A7 | -0.573998579 | 0.00000609917 | -0.288727655669816 | 0.353442089238038 | -1 | TRUE | FALSE | 1 | Hahn_only | -1.301 | 0.00000001092 | TRUE | TRUE |
| RNF130 | -0.125522775 | 0.017498906 | -0.172493734569144 | 0.336660513312114 | -1 | TRUE | FALSE | 1 | Hahn_only | 0.022 | 0.7536 | FALSE | FALSE |
| NPPA | 3.258456016 | 0.00000000148568 | 2.06621413685085 | 0.35495358679081 | 1 | TRUE | FALSE | 1 | Hahn_only | 1.021 | 0.03374 | TRUE | TRUE |
| ADAMTS5 | -1.679365086 | 6.86209E-21 | -0.497222895833064 | 0.355511384827992 | -1 | TRUE | FALSE | 1 | Hahn_only | -1.002 | 0.0002689 | TRUE | TRUE |
| SEPSECS | 0.313302992 | 0.00000737736 | 0.19868342991162 | 0.355842906602762 | 1 | TRUE | FALSE | 1 | Hahn_only | 0.016 | 0.8797 | TRUE | FALSE |
| SERPINI1 | 0.775943533 | 4.06279E-12 | 0.450822236398375 | 0.357473354841689 | 1 | TRUE | FALSE | 1 | Hahn_only | 1.115 | 1.96E-10 | TRUE | TRUE |
| GRM1 | 0.831632014 | 0.000108015 | 0.944749972384558 | 0.357707779424458 | 1 | TRUE | FALSE | 1 | Hahn_only | 0.935 | 0.005634 | TRUE | TRUE |
| KBTBD2 | -0.134093276 | 0.011409227 | -0.131105107161827 | 0.346620275087665 | -1 | TRUE | FALSE | 1 | Hahn_only | 0.071 | 0.3059 | FALSE | FALSE |
| NLGN2 | -0.215405797 | 0.024218378 | -0.345352653084254 | 0.336660513312114 | -1 | TRUE | FALSE | 1 | Hahn_only | -0.115 | 0.5211 | TRUE | FALSE |
| IRX5 | 0.455620834 | 0.004362817 | 0.916209282227393 | 0.357205008246487 | 1 | TRUE | FALSE | 1 | Hahn_only | 0.505 | 0.03336 | TRUE | TRUE |
| MTND4P12 | 0.828452814 | 0.000773766 | 0.574689838142977 | 0.362285138992483 | 1 | TRUE | FALSE | 1 | Hahn_only | | | | FALSE |
| CCND1 | 0.547632308 | 2.0443E-13 | 0.137025258752116 | 0.364510047563543 | 1 | TRUE | FALSE | 1 | Hahn_only | 0.553 | 0.01475 | TRUE | TRUE |
| CHST7 | -0.842119596 | 0.00000000219758 | -0.29162788401488 | 0.364510047563543 | -1 | TRUE | FALSE | 1 | Hahn_only | -1.317 | 0.00000001272 | TRUE | TRUE |
| MALT1 | -0.271054225 | 0.000000153266 | -0.188188649186566 | 0.364510047563543 | -1 | TRUE | FALSE | 1 | Hahn_only | -0.034 | 0.6796 | TRUE | FALSE |
| PTPN13 | -0.26826338 | 0.04520842 | -0.326110428263131 | 0.319301803126217 | -1 | TRUE | FALSE | 1 | Hahn_only | 0.434 | 0.00762 | FALSE | TRUE |
| IMPACT | 0.181600537 | 0.003149125 | 0.138613894817468 | 0.36138567727983 | 1 | TRUE | FALSE | 1 | Hahn_only | 0.221 | 0.0201 | TRUE | TRUE |
| FHOD3 | 0.194353075 | 0.019179651 | 0.15770739867235 | 0.345751325197226 | 1 | TRUE | FALSE | 1 | Hahn_only | 0.226 | 0.211 | TRUE | FALSE |
| SLC16A9 | 1.428691029 | 7.39693E-14 | 0.626376890344955 | 0.36547140506562 | 1 | TRUE | FALSE | 1 | Hahn_only | 1.079 | 0.000006214 | TRUE | TRUE |
| C9orf85 | 0.359180418 | 9.89171E-11 | 0.267999610517093 | 0.366222490159296 | 1 | TRUE | FALSE | 1 | Hahn_only | 0.239 | 0.00006192 | TRUE | TRUE |
| DPM1 | 0.375264328 | 5.27424E-10 | 0.162307669524377 | 0.366222490159296 | 1 | TRUE | FALSE | 1 | Hahn_only | 0.025 | 0.7406 | TRUE | FALSE |
| CD109 | -0.995348413 | 1.92763E-17 | -0.33291009547384 | 0.367181910809269 | -1 | TRUE | FALSE | 1 | Hahn_only | -0.116 | 0.4634 | TRUE | FALSE |
| BBS10 | 0.147995492 | 0.025236002 | 0.23048377125258 | 0.344250442996739 | 1 | TRUE | FALSE | 1 | Hahn_only | | | | FALSE |
| MT-RNR1 | 0.409535673 | 0.00000453839 | 0.394336341355413 | 0.369514940971645 | 1 | TRUE | FALSE | 1 | Hahn_only | | | | FALSE |
| OST4 | 0.299860551 | 0.0000000709861 | 0.140022463175477 | 0.371680005941942 | 1 | TRUE | FALSE | 1 | Hahn_only | | | | FALSE |
| LINC01088 | -2.062805892 | 3.41369E-29 | -0.482965447030572 | 0.374023832590922 | -1 | TRUE | FALSE | 1 | Hahn_only | -2.024 | 0.0000001201 | TRUE | TRUE |
| SLC25A27 | 0.448163109 | 0.002730334 | 0.173925603822419 | 0.372385389056132 | 1 | TRUE | FALSE | 1 | Hahn_only | -0.059 | 0.5843 | FALSE | FALSE |
| C1orf115 | -0.240527236 | 0.031840499 | -0.24665009797118 | 0.344250442996739 | -1 | TRUE | FALSE | 1 | Hahn_only | 0.306 | 0.2298 | FALSE | FALSE |
| FBLN5 | -0.585135256 | 0.00000218482 | -0.278164916657972 | 0.376510890445982 | -1 | TRUE | FALSE | 1 | Hahn_only | -0.607 | 0.007571 | TRUE | TRUE |
| CBX8 | 0.408718189 | 0.000000371431 | 0.346262494022512 | 0.376588754422841 | 1 | TRUE | FALSE | 1 | Hahn_only | | | | FALSE |
| SASH1 | -0.411256665 | 0.000000599587 | -0.170737157988087 | 0.378833551560777 | -1 | TRUE | FALSE | 1 | Hahn_only | 0.24 | 0.09472 | FALSE | FALSE |
| SKA2 | 0.262164564 | 0.00000692109 | 0.160675298075166 | 0.378833551560777 | 1 | TRUE | FALSE | 1 | Hahn_only | 0.249 | 0.001104 | TRUE | TRUE |
| TUFT1 | 0.23527241 | 0.030803858 | 0.270886315442481 | 0.348746999962388 | 1 | TRUE | FALSE | 1 | Hahn_only | 0.25 | 0.06115 | TRUE | FALSE |
| COX7A2L | 0.203386016 | 0.0000186474 | 0.162864583914186 | 0.379915799748847 | 1 | TRUE | FALSE | 1 | Hahn_only | -0.301 | 0.0001961 | FALSE | TRUE |
| MAML2 | -0.281456218 | 0.001920712 | -0.185839262672331 | 0.379562439979171 | -1 | TRUE | FALSE | 1 | Hahn_only | -0.204 | 0.2331 | TRUE | FALSE |
| PKD1P6 | -0.359666315 | 0.001326071 | -0.225861381832123 | 0.380457929732681 | -1 | TRUE | FALSE | 1 | Hahn_only | | | | FALSE |
| GATA2-AS1 | -0.889209564 | 4.8698E-20 | -0.333933465459184 | 0.381964784519088 | -1 | TRUE | FALSE | 1 | Hahn_only | -0.136 | 0.4826 | TRUE | FALSE |

| gene | hahn_logFC | hahn_padj | meyer_logFC | meyer_FDR | direction | sig_hahn | sig_meyer | n_sig_bulk | sig_source | sc_logFC_pseudobulk | sc_adjP_pseudobulk | sc_same_direction | sc_sig_adjP_lt0.05 |
|---|---|---|---|---|---|---|---|---|---|---|---|---|---|
| SKI | -0.22825864 | 0.0000447409 | -0.124551557008197 | 0.381964784519088 | -1 | TRUE | FALSE | 1 | Hahn_only | -0.083 | 0.3455 | TRUE | FALSE |
| LINC00963 | -0.412630173 | 0.00000177589 | -0.294881574796832 | 0.384208926256685 | -1 | TRUE | FALSE | 1 | Hahn_only | -0.227 | 0.008327 | TRUE | TRUE |
| SWI5 | 0.310624932 | 0.000000829337 | 0.254510159971214 | 0.385204288437501 | 1 | TRUE | FALSE | 1 | Hahn_only | 0.147 | 0.011 | TRUE | TRUE |
| KATNAL2 | 0.331144972 | 0.029286803 | 0.364949027718366 | 0.35843364034137 | 1 | TRUE | FALSE | 1 | Hahn_only | 0.297 | 0.06153 | TRUE | FALSE |
| PPDPF | 0.935037927 | 2.17265E-18 | 0.194805743681423 | 0.388053318014585 | 1 | TRUE | FALSE | 1 | Hahn_only | | | | FALSE |
| ZSWIM5 | 0.4648881 | 0.0000237898 | 0.36946798882433 | 0.388933673333936 | 1 | TRUE | FALSE | 1 | Hahn_only | 0.73 | 0.0000000441 | TRUE | TRUE |
| CYFIP1 | -0.291925285 | 0.000000884409 | -0.137728537226136 | 0.38912543426751 | -1 | TRUE | FALSE | 1 | Hahn_only | 0.039 | 0.5721 | FALSE | FALSE |
| TOM1 | -0.28306622 | 0.0000147674 | -0.14941882188924 | 0.38912543426751 | -1 | TRUE | FALSE | 1 | Hahn_only | -0.248 | 0.01795 | TRUE | TRUE |
| LHX6 | -0.649971214 | 0.000146404 | -0.374410978753334 | 0.38912543426751 | -1 | TRUE | FALSE | 1 | Hahn_only | 0.201 | 0.5633 | FALSE | FALSE |
| LILRB5 | -0.762970645 | 0.000478157 | -0.540174565020749 | 0.392476583955165 | -1 | TRUE | FALSE | 1 | Hahn_only | -0.514 | 0.04707 | TRUE | TRUE |
| IRS2 | -1.406278004 | 1.96105E-19 | -0.230106749325908 | 0.394146071826101 | -1 | TRUE | FALSE | 1 | Hahn_only | -1.321 | 0.00000004079 | TRUE | TRUE |
| MIR100HG | 0.430247198 | 0.00000158782 | 0.184868849613778 | 0.395301894593027 | 1 | TRUE | FALSE | 1 | Hahn_only | 1.097 | 0.00000008982 | TRUE | TRUE |
| PLXNB1 | -0.44945963 | 4.74714E-13 | -0.160849662771906 | 0.39531655652497 | -1 | TRUE | FALSE | 1 | Hahn_only | -0.467 | 0.0004258 | TRUE | TRUE |
| PCBP2 | 0.308274233 | 7.08812E-10 | 0.121405840192252 | 0.39531655652497 | 1 | TRUE | FALSE | 1 | Hahn_only | -0.152 | 0.007603 | FALSE | TRUE |
| TMEM222 | 0.192677089 | 0.0000441548 | 0.21214401336231 | 0.39531655652497 | 1 | TRUE | FALSE | 1 | Hahn_only | 0.153 | 0.009956 | TRUE | TRUE |
| KCTD21-AS1 | 0.747571749 | 0.000137144 | 0.824053209867007 | 0.395301894593027 | 1 | TRUE | FALSE | 1 | Hahn_only | 0.298 | 0.058 | TRUE | FALSE |
| LIMS2 | -0.242806672 | 0.000832239 | -0.180667989261628 | 0.39531655652497 | -1 | TRUE | FALSE | 1 | Hahn_only | -0.369 | 0.001795 | TRUE | TRUE |
| MYO7A | -0.534835423 | 0.001097114 | -0.32600231020558 | 0.395301894593027 | -1 | TRUE | FALSE | 1 | Hahn_only | 0.123 | 0.5658 | FALSE | FALSE |
| CALHM2 | -0.30658189 | 0.000685198 | -0.315655579368028 | 0.396116944454038 | -1 | TRUE | FALSE | 1 | Hahn_only | -0.173 | 0.2466 | TRUE | FALSE |
| AP001000.1 | -0.434828593 | 0.000000766852 | -0.240616881045557 | 0.39805049229596 | -1 | TRUE | FALSE | 1 | Hahn_only | | | | FALSE |
| MIPOL1 | -0.209697674 | 0.003208137 | -0.189647973601177 | 0.395301894593027 | -1 | TRUE | FALSE | 1 | Hahn_only | 0.123 | 0.1216 | FALSE | FALSE |
| BTBD6 | -0.1877272 | 0.000685938 | -0.180827162130616 | 0.398619709030512 | -1 | TRUE | FALSE | 1 | Hahn_only | -0.072 | 0.7449 | TRUE | FALSE |
| COLQ | 0.607003912 | 0.028189922 | 0.801759621658523 | 0.372385389056132 | 1 | TRUE | FALSE | 1 | Hahn_only | 0.419 | 0.1688 | TRUE | FALSE |
| ID1 | -0.639754241 | 0.00000000522056 | -0.307824849019863 | 0.401772381660142 | -1 | TRUE | FALSE | 1 | Hahn_only | -1.086 | 0.0000589 | TRUE | TRUE |
| PHF14 | -0.138569735 | 0.003731412 | -0.111704928735938 | 0.39805049229596 | -1 | TRUE | FALSE | 1 | Hahn_only | 0.316 | 0.00009656 | FALSE | TRUE |
| UNG | 0.493021758 | 1.42334E-15 | 0.163160430220933 | 0.402991411219603 | 1 | TRUE | FALSE | 1 | Hahn_only | 0.076 | 0.5922 | TRUE | FALSE |
| MYL2 | 0.248255222 | 0.037729525 | 0.256629915193466 | 0.366332740772022 | 1 | TRUE | FALSE | 1 | Hahn_only | 1.283 | 0.0001696 | TRUE | TRUE |
| SH3D21 | 1.09643815 | 9.59512E-12 | 0.361439948035521 | 0.405090225697883 | 1 | TRUE | FALSE | 1 | Hahn_only | 0.483 | 0.00001365 | TRUE | TRUE |
| LRRC32 | -0.757484783 | 2.50873E-16 | -0.262551127747434 | 0.405392196861879 | -1 | TRUE | FALSE | 1 | Hahn_only | -0.155 | 0.3888 | TRUE | FALSE |
| CRYBB2P1 | 0.469389001 | 0.0000219535 | 0.279823143889753 | 0.408026991656892 | 1 | TRUE | FALSE | 1 | Hahn_only | | | | FALSE |
| ORC6 | 0.331589891 | 0.015546086 | 0.535641430870596 | 0.392583685367614 | 1 | TRUE | FALSE | 1 | Hahn_only | -0.062 | 0.7759 | FALSE | FALSE |
| KDM7A | -0.384774811 | 0.000000128614 | -0.130227827316637 | 0.410132323016916 | -1 | TRUE | FALSE | 1 | Hahn_only | -0.332 | 0.00006418 | TRUE | TRUE |
| TMEM144 | 0.374370876 | 0.00000368161 | 0.260369093369144 | 0.412597149571955 | 1 | TRUE | FALSE | 1 | Hahn_only | 0.106 | 0.5224 | TRUE | FALSE |
| AC007325.2 | -1.259331501 | 0.00000657369 | -0.611446443761931 | 0.413904035260575 | -1 | TRUE | FALSE | 1 | Hahn_only | | | | FALSE |
| TTC23 | 0.131954816 | 0.043059643 | 0.161006385186014 | 0.374023832590922 | 1 | TRUE | FALSE | 1 | Hahn_only | 0.017 | 0.8371 | TRUE | FALSE |
| SSNA1 | -0.151994837 | 0.025900537 | -0.206031741288187 | 0.392507712638417 | -1 | TRUE | FALSE | 1 | Hahn_only | -1.387 | 0.00008335 | TRUE | TRUE |
| CTNNBIP1 | -0.079990023 | 0.331675336 | -0.254461351781832 | 0.08693781355499 | -1 | FALSE | TRUE | 1 | Meyer_only | 0.021 | 0.8506 | FALSE | FALSE |
| PLEKHB1 | 0.854116783 | 0.00000000484795 | 0.431983811631321 | 0.419564280786417 | 1 | TRUE | FALSE | 1 | Hahn_only | | | | FALSE |
| STX5 | -0.107971366 | 0.033883424 | -0.164686232030691 | 0.386193616709303 | -1 | TRUE | FALSE | 1 | Hahn_only | -0.222 | 0.00004643 | TRUE | TRUE |
| MTURN | 0.298997751 | 0.013286994 | 0.176918629760911 | 0.40689517494529 | 1 | TRUE | FALSE | 1 | Hahn_only | 0.235 | 0.03763 | TRUE | TRUE |
| ATP6V0A1 | -0.259902807 | 0.0000001214 | -0.124831039440616 | 0.421218774907149 | -1 | TRUE | FALSE | 1 | Hahn_only | 0.078 | 0.1598 | FALSE | FALSE |
| HPRT1 | 0.188732628 | 0.004630587 | 0.201360958861544 | 0.416743923156421 | 1 | TRUE | FALSE | 1 | Hahn_only | 0.138 | 0.05441 | TRUE | FALSE |
| PLTP | -0.961626731 | 2.25409E-10 | -0.299931034191257 | 0.422997987586424 | -1 | TRUE | FALSE | 1 | Hahn_only | -1.019 | 0.0004176 | TRUE | TRUE |
| SP1 | -0.214000372 | 0.000129355 | -0.0888270253853608 | 0.422997987586424 | -1 | TRUE | FALSE | 1 | Hahn_only | -0.162 | 0.002113 | TRUE | TRUE |
| DDX60L | 0.220325076 | 0.015546086 | 0.25114145781675 | 0.408026991656892 | 1 | TRUE | FALSE | 1 | Hahn_only | 0.237 | 0.2161 | TRUE | FALSE |
| RNASE1 | -0.294600498 | 0.001569354 | -0.210600352195168 | 0.422299906708952 | -1 | TRUE | FALSE | 1 | Hahn_only | -0.241 | 0.1842 | TRUE | FALSE |
| PIM3 | -0.567410863 | 0.00000000833953 | -0.234246079454571 | 0.424716660041334 | -1 | TRUE | FALSE | 1 | Hahn_only | -0.728 | 0.0004294 | TRUE | TRUE |
| ZNF268 | 0.168437601 | 0.002921648 | 0.156251000027841 | 0.422997987586424 | 1 | TRUE | FALSE | 1 | Hahn_only | -0.012 | 0.8983 | FALSE | FALSE |
| GSDMB | 0.813598384 | 0.0000399904 | 0.295086859738845 | 0.426425236473434 | 1 | TRUE | FALSE | 1 | Hahn_only | 0.15 | 0.3552 | TRUE | FALSE |
| CORO2B | -0.613283152 | 1.85937E-10 | -0.307350693226256 | 0.426467677072073 | -1 | TRUE | FALSE | 1 | Hahn_only | -0.648 | 0.0001226 | TRUE | TRUE |
| CDK13 | -0.159415466 | 0.000023031 | -0.079312536209058 | 0.426486305849442 | -1 | TRUE | FALSE | 1 | Hahn_only | 0.141 | 0.0006781 | FALSE | TRUE |
| OXR1 | -0.230574862 | 0.0000562644 | -0.0914491010622493 | 0.426486305849442 | -1 | TRUE | FALSE | 1 | Hahn_only | 0.196 | 0.07554 | FALSE | FALSE |
| RIPOR1 | -0.103730634 | 0.024380161 | -0.108912862555027 | 0.402256067999063 | -1 | TRUE | FALSE | 1 | Hahn_only | 0.204 | 0.01054 | FALSE | TRUE |
| TOR1B | -0.18861487 | 0.000256226 | -0.216057010869506 | 0.426515647719891 | -1 | TRUE | FALSE | 1 | Hahn_only | 0.316 | 0.0006373 | FALSE | TRUE |
| C16orf89 | 1.662223748 | 2.64339E-10 | 0.803654060449812 | 0.427579835694849 | 1 | TRUE | FALSE | 1 | Hahn_only | 1.095 | 0.000002117 | TRUE | TRUE |
| LMAN2L | 0.188283362 | 0.002166433 | 0.166988817458454 | 0.426094886624562 | 1 | TRUE | FALSE | 1 | Hahn_only | 0.019 | 0.8256 | TRUE | FALSE |

| gene | hahn_logFC | hahn_padj | meyer_logFC | meyer_FDR | direction | sig_hahn | sig_meyer | n_sig_bulk | sig_source | sc_logFC_pseudobulk | sc_adjP_pseudobulk | sc_same_direction | sc_sig_adjP_lt0.05 |
|---|---|---|---|---|---|---|---|---|---|---|---|---|---|
| C20orf194 | 0.299106438 | 0.0000136474 | 0.117161167415806 | 0.428677919019809 | 1 | TRUE | FALSE | 1 | Hahn_only | 0.242 | 0.00006498 | TRUE | TRUE |
| NRK | 0.984895892 | 9.8435E-13 | 0.479287004953641 | 0.429348073165639 | 1 | TRUE | FALSE | 1 | Hahn_only | 1.402 | 0.0000004326 | TRUE | TRUE |
| HERC2P2 | -0.976326599 | 0.00000000608966 | -0.415990523627218 | 0.43089936478854 | -1 | TRUE | FALSE | 1 | Hahn_only | | | | FALSE |
| THY1 | 1.223488426 | 0.000137144 | 0.787099898226421 | 0.43089936478854 | 1 | TRUE | FALSE | 1 | Hahn_only | | | | FALSE |
| FMNL2 | -0.228982478 | 0.008220308 | -0.168361884494539 | 0.422997987586424 | -1 | TRUE | FALSE | 1 | Hahn_only | -0.363 | 0.000582 | TRUE | TRUE |
| THAP2 | 0.30735917 | 0.001914632 | 0.328633850734421 | 0.43089936478854 | 1 | TRUE | FALSE | 1 | Hahn_only | 0.893 | 0.00000003101 | TRUE | TRUE |
| THBD | -0.885056639 | 7.50115E-10 | -0.337698027973979 | 0.432936990539255 | -1 | TRUE | FALSE | 1 | Hahn_only | -0.686 | 0.01482 | TRUE | TRUE |
| APOB | -0.969102033 | 0.000000437484 | -0.36681589723585 | 0.432936990539255 | -1 | TRUE | FALSE | 1 | Hahn_only | -0.6 | 0.04274 | TRUE | TRUE |
| IL34 | 1.407658918 | 6.08638E-21 | 0.46078709305482 | 0.433325459271277 | 1 | TRUE | FALSE | 1 | Hahn_only | 1.449 | 0.00000007112 | TRUE | TRUE |
| AC116533.1 | -0.275258959 | 0.011012044 | -0.358802790992423 | 0.422997987586424 | -1 | TRUE | FALSE | 1 | Hahn_only | | | | FALSE |
| ICAM1 | -0.482115291 | 0.000194971 | -0.340265851065365 | 0.434248249978217 | -1 | TRUE | FALSE | 1 | Hahn_only | -0.023 | 0.9284 | TRUE | FALSE |
| ORAI3 | 0.334597231 | 0.0000162339 | 0.498972567341142 | 0.435723541904429 | 1 | TRUE | FALSE | 1 | Hahn_only | 0.222 | 0.2448 | TRUE | FALSE |
| HES1 | -0.332959269 | 0.043735437 | -0.51057118540787 | 0.394027618913642 | -1 | TRUE | FALSE | 1 | Hahn_only | 0.094 | 0.7564 | FALSE | FALSE |
| C3 | -1.203097786 | 0.00000000950905 | -0.832698767780548 | 0.438416443536066 | -1 | TRUE | FALSE | 1 | Hahn_only | -0.779 | 0.0005302 | TRUE | TRUE |
| STK38L | 0.316968757 | 0.005078506 | 0.288042784843434 | 0.434248249978217 | 1 | TRUE | FALSE | 1 | Hahn_only | 0.301 | 0.02058 | TRUE | TRUE |
| VIT | -1.106605696 | 0.00000000439294 | -0.74512036860053 | 0.440449695107082 | -1 | TRUE | FALSE | 1 | Hahn_only | -1.096 | 0.000006336 | TRUE | TRUE |
| WRN | -0.376394512 | 7.18604E-12 | -0.148977793987418 | 0.44103564234217 | -1 | TRUE | FALSE | 1 | Hahn_only | -0.088 | 0.1213 | TRUE | FALSE |
| PTPRS | -0.254248764 | 0.007012291 | -0.198066459239081 | 0.435078743930541 | -1 | TRUE | FALSE | 1 | Hahn_only | -0.561 | 0.00004439 | TRUE | TRUE |
| MRPS21 | 0.207447348 | 0.0000185735 | 0.13532852541913 | 0.442785102447484 | 1 | TRUE | FALSE | 1 | Hahn_only | -0.197 | 0.009674 | FALSE | TRUE |
| SEC63 | -0.348918674 | 1.35719E-23 | -0.107845553090623 | 0.443043622829648 | -1 | TRUE | FALSE | 1 | Hahn_only | -0.1 | 0.02519 | TRUE | TRUE |
| BPNT1 | 0.213059728 | 0.00000162009 | 0.15133126037645 | 0.444326059658827 | 1 | TRUE | FALSE | 1 | Hahn_only | 0.183 | 0.02825 | TRUE | TRUE |
| CREBBP | -0.243059315 | 0.000091292 | -0.0883368219078872 | 0.444326059658827 | -1 | TRUE | FALSE | 1 | Hahn_only | 0.044 | 0.3271 | FALSE | FALSE |
| TC2N | -1.066644866 | 0.000000604809 | -0.69864477158871 | 0.445568274537073 | -1 | TRUE | FALSE | 1 | Hahn_only | -1.244 | 0.0000003687 | TRUE | TRUE |
| RARRES1 | -3.066147893 | 5.61718E-29 | -1.10874030636036 | 0.445682258833863 | -1 | TRUE | FALSE | 1 | Hahn_only | -1.027 | 0.000000813 | TRUE | TRUE |
| ANKLE2 | -0.265515607 | 4.25861E-11 | -0.0866596640848255 | 0.445682258833863 | -1 | TRUE | FALSE | 1 | Hahn_only | -0.187 | 0.00466 | TRUE | TRUE |
| JUP | -0.276052559 | 0.0000991909 | -0.133256461191758 | 0.44591660090636 | -1 | TRUE | FALSE | 1 | Hahn_only | -0.223 | 0.0775 | TRUE | FALSE |
| RPS2P32 | 0.392671246 | 0.002055452 | 0.436958003979083 | 0.445682258833863 | 1 | TRUE | FALSE | 1 | Hahn_only | | | | FALSE |
| ZW10 | -0.139719087 | 0.00266464 | -0.145572183880213 | 0.445568274537073 | -1 | TRUE | FALSE | 1 | Hahn_only | -0.057 | 0.446 | TRUE | FALSE |
| TRUB1 | 0.214255328 | 0.043909407 | 0.244561557390709 | 0.405530430679819 | 1 | TRUE | FALSE | 1 | Hahn_only | 0.282 | 0.04051 | TRUE | TRUE |
| CCDC12 | 0.163688992 | 0.009554837 | 0.148312269078491 | 0.440141239766194 | 1 | TRUE | FALSE | 1 | Hahn_only | -0.194 | 0.00146 | FALSE | TRUE |
| TMED4 | 0.2251343 | 0.00000000444722 | 0.0925415975719975 | 0.451586984174947 | 1 | TRUE | FALSE | 1 | Hahn_only | -0.283 | 0.00403 | FALSE | TRUE |
| ARRDC3 | 0.576035753 | 0.000000242598 | 0.232910747284727 | 0.451586984174947 | 1 | TRUE | FALSE | 1 | Hahn_only | -0.087 | 0.6753 | FALSE | FALSE |
| PCDHGB5 | -0.394226828 | 0.0000023533 | -0.173230524073724 | 0.451586984174947 | -1 | TRUE | FALSE | 1 | Hahn_only | | | | FALSE |
| MCOLN1 | -0.426387053 | 7.22668E-13 | -0.212387698529243 | 0.452361181994827 | -1 | TRUE | FALSE | 1 | Hahn_only | -0.163 | 0.25 | TRUE | FALSE |
| ADH1B | -1.290043988 | 0.0000000441417 | -0.418568939189108 | 0.452361181994827 | -1 | TRUE | FALSE | 1 | Hahn_only | -1.868 | 0.00000002986 | TRUE | TRUE |
| LNX1 | -0.479003552 | 0.000209175 | -0.347048190553289 | 0.454603367108028 | -1 | TRUE | FALSE | 1 | Hahn_only | 0.034 | 0.9113 | FALSE | FALSE |
| ZSCAN16-AS1 | 0.267509169 | 0.002201377 | 0.303720217898972 | 0.452837451825855 | 1 | TRUE | FALSE | 1 | Hahn_only | 0.071 | 0.3097 | TRUE | FALSE |
| ANP32A | 0.209713755 | 0.00000316514 | 0.125045950380556 | 0.457292267538091 | 1 | TRUE | FALSE | 1 | Hahn_only | 0.204 | 0.006876 | TRUE | TRUE |
| BIRC2 | -0.253163342 | 0.0000000227938 | -0.101463541524 | 0.457835362604855 | -1 | TRUE | FALSE | 1 | Hahn_only | -0.038 | 0.6054 | TRUE | FALSE |
| SYNE1 | -0.161731424 | 0.024935036 | -0.126819684921895 | 0.434248249978217 | -1 | TRUE | FALSE | 1 | Hahn_only | -0.216 | 0.07903 | TRUE | FALSE |
| BRSK1 | 0.65212235 | 0.000207371 | 0.430214565295743 | 0.459070916829991 | 1 | TRUE | FALSE | 1 | Hahn_only | 0.303 | 0.06445 | TRUE | FALSE |
| MAFK | 0.344730085 | 0.002761509 | 0.222643856835123 | 0.456781979466255 | 1 | TRUE | FALSE | 1 | Hahn_only | 0.192 | 0.2074 | TRUE | FALSE |
| CTSH | -0.349238614 | 0.000142882 | -0.190393596808962 | 0.459875603029666 | -1 | TRUE | FALSE | 1 | Hahn_only | -0.008 | 0.9725 | TRUE | FALSE |
| TMEM255B | 0.374056851 | 0.014652041 | 0.276303268249489 | 0.445682258833863 | 1 | TRUE | FALSE | 1 | Hahn_only | 0.422 | 0.03004 | TRUE | TRUE |
| NDUFB8 | 0.27706728 | 0.007840256 | 0.247377059421553 | 0.452837451825855 | 1 | TRUE | FALSE | 1 | Hahn_only | -0.4 | 0.001459 | FALSE | TRUE |
| AP2A2 | -0.126748684 | 0.001645926 | -0.0781086835015227 | 0.459070916829991 | -1 | TRUE | FALSE | 1 | Hahn_only | -0.266 | 0.002755 | TRUE | TRUE |
| ZNF699 | -0.371132813 | 0.000399973 | -0.234986539171419 | 0.461333935163816 | -1 | TRUE | FALSE | 1 | Hahn_only | 0.044 | 0.675 | FALSE | FALSE |
| CNST | -0.580366246 | 1.41175E-16 | -0.110753791375677 | 0.461830595719107 | -1 | TRUE | FALSE | 1 | Hahn_only | -0.23 | 0.002882 | TRUE | TRUE |
| SH3BP4 | -0.468087967 | 4.99659E-12 | -0.215460778759721 | 0.461830595719107 | -1 | TRUE | FALSE | 1 | Hahn_only | 0.105 | 0.4533 | FALSE | FALSE |
| DPYD | -0.311921903 | 0.000268373 | -0.174234323362544 | 0.461830595719107 | -1 | TRUE | FALSE | 1 | Hahn_only | -0.165 | 0.03513 | TRUE | TRUE |
| GPATCH3 | -0.129334852 | 0.009698162 | -0.175956520795675 | 0.452512412426685 | -1 | TRUE | FALSE | 1 | Hahn_only | -0.157 | 0.08202 | TRUE | FALSE |
| AC007541.1 | 0.553649037 | 3.31224E-10 | 0.403939630901957 | 0.462295942744612 | 1 | TRUE | FALSE | 1 | Hahn_only | -0.127 | 0.6463 | FALSE | FALSE |
| SLC5A6 | -0.347002582 | 0.00000196846 | -0.230851024356534 | 0.462295942744612 | -1 | TRUE | FALSE | 1 | Hahn_only | -0.482 | 0.006674 | TRUE | TRUE |
| PARS2 | 0.209207325 | 0.000697929 | 0.264792319618521 | 0.461830595719107 | 1 | TRUE | FALSE | 1 | Hahn_only | 0.106 | 0.5778 | TRUE | FALSE |
| GJA3 | 0.442618042 | 0.00000133261 | 0.190914599815621 | 0.46267203867483 | 1 | TRUE | FALSE | 1 | Hahn_only | 0.636 | 0.001676 | TRUE | TRUE |
| HMGB3 | 0.355504805 | 0.013694661 | 0.368091764184188 | 0.449687243861192 | 1 | TRUE | FALSE | 1 | Hahn_only | | | | FALSE |

| gene | hahn_logFC | hahn_padj | meyer_logFC | meyer_FDR | direction | sig_hahn | sig_meyer | n_sig_bulk | sig_source | sc_logFC_pseudobulk | sc_adjP_pseudobulk | sc_same_direction | sc_sig_adjP_lt0.05 |
|---|---|---|---|---|---|---|---|---|---|---|---|---|---|
| C10orf71-AS1 | 1.181199026 | 1.40873E-26 | 0.273383601323215 | 0.463652759024684 | 1 | TRUE | FALSE | 1 | Hahn_only | | | | FALSE |
| ILVBL | -0.185445441 | 0.001131965 | -0.126349359237171 | 0.46267203867483 | -1 | TRUE | FALSE | 1 | Hahn_only | -0.187 | 0.2347 | TRUE | FALSE |
| ADAM15 | -0.465260871 | 0.00000000399809 | -0.139541998610946 | 0.463822100770926 | -1 | TRUE | FALSE | 1 | Hahn_only | -0.258 | 0.1233 | TRUE | FALSE |
| PPCS | 0.294720871 | 0.00000274533 | 0.153473150629431 | 0.46499744861314 | 1 | TRUE | FALSE | 1 | Hahn_only | 0.011 | 0.9239 | TRUE | FALSE |
| ATL3 | -0.546020485 | 2.55733E-15 | -0.15246175725362 | 0.466729159551582 | -1 | TRUE | FALSE | 1 | Hahn_only | -0.233 | 0.004849 | TRUE | TRUE |
| TYSND1 | 0.303610489 | 0.0000574066 | 0.210542139927464 | 0.466729159551582 | 1 | TRUE | FALSE | 1 | Hahn_only | 0.122 | 0.3105 | TRUE | FALSE |
| MAML1 | -0.128789469 | 0.004295287 | -0.123889819189302 | 0.463652759024684 | -1 | TRUE | FALSE | 1 | Hahn_only | -0.094 | 0.04435 | TRUE | TRUE |
| GAS8 | 0.392683505 | 0.00000000663448 | 0.125593059471132 | 0.468627533644282 | 1 | TRUE | FALSE | 1 | Hahn_only | 0.011 | 0.9441 | TRUE | FALSE |
| SNED1 | -0.477883521 | 0.000467538 | -0.282646360946506 | 0.468536994870512 | -1 | TRUE | FALSE | 1 | Hahn_only | -0.493 | 0.001487 | TRUE | TRUE |
| LPAR1 | -0.61784421 | 0.0000830925 | -0.340844462184923 | 0.469708706352004 | -1 | TRUE | FALSE | 1 | Hahn_only | -0.728 | 0.001023 | TRUE | TRUE |
| KLHDC4 | 0.217496107 | 0.001678187 | 0.150604750951897 | 0.468942183235778 | 1 | TRUE | FALSE | 1 | Hahn_only | 0.054 | 0.6513 | TRUE | FALSE |
| PDZRN3-AS1 | 0.435707193 | 0.008095535 | 0.96008399737229 | 0.462634661986034 | 1 | TRUE | FALSE | 1 | Hahn_only | -0.108 | 0.6813 | FALSE | FALSE |
| TRAPPC2 | 0.322359589 | 0.000000329428 | 0.245188658194917 | 0.471000711718152 | 1 | TRUE | FALSE | 1 | Hahn_only | 0.017 | 0.8353 | TRUE | FALSE |
| EVA1C | -1.007307632 | 4.76833E-35 | -0.213990996247065 | 0.471686200787305 | -1 | TRUE | FALSE | 1 | Hahn_only | -0.572 | 0.0000004122 | TRUE | TRUE |
| AKR1C1 | -1.402099741 | 2.85223E-20 | -0.300967663244743 | 0.473998861310168 | -1 | TRUE | FALSE | 1 | Hahn_only | -1.254 | 0.00007972 | TRUE | TRUE |
| RXRA | -0.381527672 | 2.65645E-10 | -0.135210025046475 | 0.474908989786191 | -1 | TRUE | FALSE | 1 | Hahn_only | 0.159 | 0.05923 | FALSE | FALSE |
| LPIN2 | -0.364314169 | 0.000000119286 | -0.169657651368758 | 0.474908989786191 | -1 | TRUE | FALSE | 1 | Hahn_only | -0.139 | 0.1384 | TRUE | FALSE |
| CPNE8 | -0.498376287 | 0.00000068792 | -0.186834275312436 | 0.474908989786191 | -1 | TRUE | FALSE | 1 | Hahn_only | -0.198 | 0.1182 | TRUE | FALSE |
| FBLN2 | -0.141089977 | 0.404995741 | -0.472332895573034 | 0.0706834670948513 | -1 | FALSE | TRUE | 1 | Meyer_only | -0.526 | 0.02968 | TRUE | TRUE |
| PPP1R14A | -0.276186895 | 0.020173194 | -0.250203927397894 | 0.457907774720601 | -1 | TRUE | FALSE | 1 | Hahn_only | -0.157 | 0.4668 | TRUE | FALSE |
| DENND4B | -0.167940862 | 0.000411854 | -0.108111695420166 | 0.478019759506193 | -1 | TRUE | FALSE | 1 | Hahn_only | -0.024 | 0.7125 | TRUE | FALSE |
| AKAP12 | -0.673996293 | 0.00000531307 | -0.228460236949413 | 0.479458287995631 | -1 | TRUE | FALSE | 1 | Hahn_only | -0.189 | 0.367 | TRUE | FALSE |
| HELB | 0.490878407 | 0.0000857662 | 0.319124739096007 | 0.479428376264943 | 1 | TRUE | FALSE | 1 | Hahn_only | 0.513 | 0.00002577 | TRUE | TRUE |
| MTCH1 | -0.493602228 | 1.57192E-27 | -0.084860152633505 | 0.479850121643225 | -1 | TRUE | FALSE | 1 | Hahn_only | -1.085 | 0.00000001155 | TRUE | TRUE |
| MTIF3 | -0.230851518 | 0.000402366 | -0.125143878289636 | 0.479458287995631 | -1 | TRUE | FALSE | 1 | Hahn_only | 0.121 | 0.07064 | FALSE | FALSE |
| DOC2B | -0.500870556 | 0.000135659 | -0.330435849405461 | 0.479850121643225 | -1 | TRUE | FALSE | 1 | Hahn_only | 0.081 | 0.7554 | FALSE | FALSE |
| TMCC1 | 0.176942941 | 0.001010962 | 0.117986524767174 | 0.479214818556476 | 1 | TRUE | FALSE | 1 | Hahn_only | 0.002 | 0.9678 | TRUE | FALSE |
| PARP6 | -0.062805627 | 0.420320723 | -0.227488808334214 | 0.0604412670855328 | -1 | FALSE | TRUE | 1 | Meyer_only | 0.061 | 0.3118 | FALSE | FALSE |
| APOL6 | 0.410571363 | 0.000368351 | 0.165815565988038 | 0.480963505420528 | 1 | TRUE | FALSE | 1 | Hahn_only | 0.44 | 0.09214 | TRUE | FALSE |
| COASY | -0.109011944 | 0.02569755 | -0.150772187075509 | 0.456846001752423 | -1 | TRUE | FALSE | 1 | Hahn_only | -0.548 | 0.0004231 | TRUE | TRUE |
| RBBP8 | -0.48049755 | 0.00000000136931 | -0.200935009696618 | 0.482664566710698 | -1 | TRUE | FALSE | 1 | Hahn_only | -0.205 | 0.01609 | TRUE | TRUE |
| PKP4 | -0.188718441 | 0.004697241 | -0.118643505392654 | 0.478019759506193 | -1 | TRUE | FALSE | 1 | Hahn_only | 0.503 | 0.00001169 | FALSE | TRUE |
| BEX1 | 0.75014584 | 0.010491504 | 1.04182044427344 | 0.473781576413396 | 1 | TRUE | FALSE | 1 | Hahn_only | | | | FALSE |
| KLHL12 | 0.177999456 | 0.00029013 | 0.111889623808607 | 0.484246184193529 | 1 | TRUE | FALSE | 1 | Hahn_only | 0.064 | 0.4405 | TRUE | FALSE |
| DUS1L | -0.096077921 | 0.040539637 | -0.130675259503548 | 0.445644302977509 | -1 | TRUE | FALSE | 1 | Hahn_only | -0.177 | 0.0083 | TRUE | TRUE |
| C1R | -1.226656446 | 7.95588E-17 | -0.390379413801084 | 0.486970805798367 | -1 | TRUE | FALSE | 1 | Hahn_only | -1.101 | 0.000007523 | TRUE | TRUE |
| HSD17B4 | -0.327432269 | 2.2072E-11 | -0.102217936456321 | 0.486970805798367 | -1 | TRUE | FALSE | 1 | Hahn_only | -0.491 | 0.000001175 | TRUE | TRUE |
| ANXA3 | -0.651701454 | 1.38628E-10 | -0.249543276448296 | 0.486970805798367 | -1 | TRUE | FALSE | 1 | Hahn_only | -0.077 | 0.7521 | TRUE | FALSE |
| MAP6 | 0.44764732 | 0.00000000586171 | 0.169194883745344 | 0.486970805798367 | 1 | TRUE | FALSE | 1 | Hahn_only | 0.517 | 0.0001036 | TRUE | TRUE |
| ENTPD6 | -0.397448297 | 0.00000000775901 | -0.141104033594398 | 0.486970805798367 | -1 | TRUE | FALSE | 1 | Hahn_only | -0.125 | 0.2229 | TRUE | FALSE |
| SNPH | 0.652138937 | 0.0000000104652 | 0.228990051774942 | 0.486970805798367 | 1 | TRUE | FALSE | 1 | Hahn_only | 0.976 | 0.00001214 | TRUE | TRUE |
| IP6K1 | -0.225264688 | 0.00000217657 | -0.151105356336506 | 0.486970805798367 | -1 | TRUE | FALSE | 1 | Hahn_only | -0.252 | 0.00005048 | TRUE | TRUE |
| UBIAD1 | -0.352146706 | 1.41063E-12 | -0.171580084232378 | 0.489850816906929 | -1 | TRUE | FALSE | 1 | Hahn_only | -0.163 | 0.0304 | TRUE | TRUE |
| EP300 | -0.395456189 | 0.0000000215863 | -0.0762256507368239 | 0.48989205454624 | -1 | TRUE | FALSE | 1 | Hahn_only | 0.065 | 0.1453 | FALSE | FALSE |
| POM121 | -0.240068334 | 0.00000116906 | -0.129691459245838 | 0.490257067829815 | -1 | TRUE | FALSE | 1 | Hahn_only | -0.188 | 0.0002015 | TRUE | TRUE |
| RBSN | -0.113275046 | 0.008845995 | -0.0982841546085464 | 0.482061488773589 | -1 | TRUE | FALSE | 1 | Hahn_only | 0.049 | 0.4504 | FALSE | FALSE |
| TOM1L2 | 0.240082695 | 0.00000109892 | 0.0995931104525673 | 0.492028149028897 | 1 | TRUE | FALSE | 1 | Hahn_only | 0.273 | 0.001295 | TRUE | TRUE |
| TTLL1 | 0.756751745 | 1.54678E-24 | 0.200399106689862 | 0.492673002875209 | 1 | TRUE | FALSE | 1 | Hahn_only | 0.753 | 0.0000000797 | TRUE | TRUE |
| NUP43 | 0.094345347 | 0.006261117 | 0.127936986341815 | 0.486970805798367 | 1 | TRUE | FALSE | 1 | Hahn_only | -0.058 | 0.3853 | FALSE | FALSE |
| NACA | -0.255762646 | 0.000000813338 | -0.162524345653624 | 0.493290737185738 | -1 | TRUE | FALSE | 1 | Hahn_only | -0.16 | 0.2848 | TRUE | FALSE |
| BICD1 | 0.239486254 | 0.031669137 | 0.189743801640472 | 0.461830595719107 | 1 | TRUE | FALSE | 1 | Hahn_only | 0.397 | 0.0001449 | TRUE | TRUE |
| GULP1 | -0.51399087 | 0.0000654138 | -0.284622238563746 | 0.493658350639411 | -1 | TRUE | FALSE | 1 | Hahn_only | 0.325 | 0.04385 | FALSE | TRUE |
| JADE3 | -0.323637001 | 0.00000262469 | -0.168861784446615 | 0.494234088017874 | -1 | TRUE | FALSE | 1 | Hahn_only | -0.117 | 0.131 | TRUE | FALSE |
| UFD1 | -0.12598853 | 0.007456347 | -0.13176668104903 | 0.486970805798367 | -1 | TRUE | FALSE | 1 | Hahn_only | -0.214 | 0.0008751 | TRUE | TRUE |
| AC011468.5 | 0.253317208 | 0.008056482 | 0.474822254931606 | 0.486970805798367 | 1 | TRUE | FALSE | 1 | Hahn_only | | | | FALSE |
| KLHL13 | 0.597526473 | 9.21263E-13 | 0.276634691738321 | 0.496335766738555 | 1 | TRUE | FALSE | 1 | Hahn_only | 0.792 | 0.0000003477 | TRUE | TRUE |

| gene | hahn_logFC | hahn_padj | meyer_logFC | meyer_FDR | direction | sig_hahn | sig_meyer | n_sig_bulk | sig_source | sc_logFC_pseudobulk | sc_adjP_pseudobulk | sc_same_direction | sc_sig_adjP_lt0.05 |
|---|---|---|---|---|---|---|---|---|---|---|---|---|---|
| IGHMBP2 | 0.18162842 | 0.0000512418 | 0.33610917539841 | 0.49777739630275 | 1 | TRUE | FALSE | 1 | Hahn_only | -0.019 | 0.7761 | FALSE | FALSE |
| HERC4 | 0.115751516 | 0.02893385 | 0.0833765369820879 | 0.470539369420427 | 1 | TRUE | FALSE | 1 | Hahn_only | 0.163 | 0.00742 | TRUE | TRUE |
| FECH | 0.20807261 | 0.000876873 | 0.118353068029 | 0.499171731386999 | 1 | TRUE | FALSE | 1 | Hahn_only | 0.245 | 0.01112 | TRUE | TRUE |
| SMIM3 | -1.149636499 | 2.29895E-61 | -0.211930372520798 | 0.500797064603958 | -1 | TRUE | FALSE | 1 | Hahn_only | -1.242 | 0.00000000272 | TRUE | TRUE |
| TEK | -0.40245774 | 0.000000723031 | -0.113934344986468 | 0.501110080018086 | -1 | TRUE | FALSE | 1 | Hahn_only | 0.393 | 0.06842 | FALSE | FALSE |
| MYO9B | -0.287950404 | 0.000024539 | -0.0928846016054243 | 0.501272825191692 | -1 | TRUE | FALSE | 1 | Hahn_only | -0.113 | 0.0597 | TRUE | FALSE |
| AHCTF1 | -0.614304728 | 2.10925E-24 | -0.103942090138126 | 0.501728575349942 | -1 | TRUE | FALSE | 1 | Hahn_only | -0.4 | 0.00000006805 | TRUE | TRUE |
| SHISA3 | -1.191772733 | 0.000000113464 | -0.943701368792586 | 0.501852193767052 | -1 | TRUE | FALSE | 1 | Hahn_only | -1.612 | 0.00003144 | TRUE | TRUE |
| COL4A5 | 0.312194539 | 0.015228111 | 0.304478141425456 | 0.486970805798367 | 1 | TRUE | FALSE | 1 | Hahn_only | 0.538 | 0.001949 | TRUE | TRUE |
| AC007686.3 | 0.513809952 | 0.000694273 | 0.41854780771515 | 0.501852193767052 | 1 | TRUE | FALSE | 1 | Hahn_only | -0.464 | 0.01461 | FALSE | TRUE |
| AC007743.1 | -0.474661896 | 0.001467018 | -0.306365060035044 | 0.502006775245864 | -1 | TRUE | FALSE | 1 | Hahn_only | -0.164 | 0.4742 | TRUE | FALSE |
| TNFRSF4 | 1.855095625 | 1.20814E-22 | 0.562043379259322 | 0.503658463516401 | 1 | TRUE | FALSE | 1 | Hahn_only | | | | FALSE |
| BAG1 | -0.360343861 | 0.000000232583 | -0.108341529807719 | 0.503658463516401 | -1 | TRUE | FALSE | 1 | Hahn_only | -0.877 | 0.0001715 | TRUE | TRUE |
| PIGH | -0.271147327 | 0.000000602243 | -0.219460739708714 | 0.503710870208635 | -1 | TRUE | FALSE | 1 | Hahn_only | -0.14 | 0.0543 | TRUE | FALSE |
| MFSD13A | 0.401404664 | 0.0000114386 | 0.355074309876524 | 0.503710870208635 | 1 | TRUE | FALSE | 1 | Hahn_only | 0.069 | 0.5332 | TRUE | FALSE |
| C1orf131 | 0.251614696 | 0.000138048 | 0.188096721198777 | 0.504108581752437 | 1 | TRUE | FALSE | 1 | Hahn_only | -0.017 | 0.8588 | FALSE | FALSE |
| SPN | 1.619205725 | 6.41305E-15 | 0.61729566560972 | 0.504704132216679 | 1 | TRUE | FALSE | 1 | Hahn_only | | | | FALSE |
| EDA2R | 1.010283558 | 0.0000120941 | 0.4453330829762 | 0.505302138617899 | 1 | TRUE | FALSE | 1 | Hahn_only | 0.945 | 0.00401 | TRUE | TRUE |
| MRPL36 | -0.13878167 | 0.030201699 | -0.168541665660283 | 0.475165918863596 | -1 | TRUE | FALSE | 1 | Hahn_only | | | | FALSE |
| VSNL1 | 0.479995276 | 0.000890624 | 0.239553708515564 | 0.504957413259189 | 1 | TRUE | FALSE | 1 | Hahn_only | 0.308 | 0.2639 | TRUE | FALSE |
| ARRDC3-AS1 | 0.38075377 | 0.026194506 | 0.471553439103667 | 0.480342092890984 | 1 | TRUE | FALSE | 1 | Hahn_only | -0.182 | 0.08912 | FALSE | FALSE |
| RASGEF1B | -0.296635435 | 0.0451701 | -0.368611417919781 | 0.461830595719107 | -1 | TRUE | FALSE | 1 | Hahn_only | 0.289 | 0.09803 | FALSE | FALSE |
| CHDH | -0.671487307 | 0.000486907 | -0.412882436057356 | 0.506684826383123 | -1 | TRUE | FALSE | 1 | Hahn_only | -0.407 | 0.06049 | TRUE | FALSE |
| POLE | -0.235649587 | 0.003941373 | -0.154970248235216 | 0.503710870208635 | -1 | TRUE | FALSE | 1 | Hahn_only | -0.221 | 0.003325 | TRUE | TRUE |
| GLIS3 | -0.339948327 | 0.015635014 | -0.254883140556515 | 0.493033263353301 | -1 | TRUE | FALSE | 1 | Hahn_only | -0.177 | 0.3601 | TRUE | FALSE |
| EIF4EBP2 | -0.622649633 | 2.97524E-17 | -0.11451841190678 | 0.510189674691351 | -1 | TRUE | FALSE | 1 | Hahn_only | -0.585 | 0.0002197 | TRUE | TRUE |
| ICAM2 | -0.44361789 | 0.0000000035934 | -0.190209128048076 | 0.510189674691351 | -1 | TRUE | FALSE | 1 | Hahn_only | 0.097 | 0.6576 | FALSE | FALSE |
| KIAA1217 | -0.29517041 | 0.000084006 | -0.114064711686682 | 0.510189674691351 | -1 | TRUE | FALSE | 1 | Hahn_only | -0.067 | 0.6724 | TRUE | FALSE |
| TMEM87A | -0.131424615 | 0.000968572 | -0.11481074832088 | 0.50955840584211 | -1 | TRUE | FALSE | 1 | Hahn_only | -0.021 | 0.7102 | TRUE | FALSE |
| ANKMY2 | 0.510875633 | 1.03705E-13 | 0.140434213215727 | 0.510665784402136 | 1 | TRUE | FALSE | 1 | Hahn_only | 0.654 | 0.00000004022 | TRUE | TRUE |
| HS6ST1 | -0.767882457 | 1.32563E-21 | -0.178101480083513 | 0.51113280258665 | -1 | TRUE | FALSE | 1 | Hahn_only | -0.146 | 0.117 | TRUE | FALSE |
| RAD1 | -0.437906327 | 1.39703E-12 | -0.116988911896783 | 0.512021032881363 | -1 | TRUE | FALSE | 1 | Hahn_only | -0.126 | 0.1549 | TRUE | FALSE |
| SLC9A3R1 | -0.437292964 | 0.011311003 | -0.348871389880311 | 0.500797064603958 | -1 | TRUE | FALSE | 1 | Hahn_only | 0.236 | 0.3985 | FALSE | FALSE |
| ATF4 | -0.724801214 | 1.18884E-22 | -0.115231968370231 | 0.512870405156067 | -1 | TRUE | FALSE | 1 | Hahn_only | -0.811 | 0.000001018 | TRUE | TRUE |
| FOXO4 | -0.201814627 | 0.002192133 | -0.147150658382776 | 0.510819034144564 | -1 | TRUE | FALSE | 1 | Hahn_only | | | | FALSE |
| ZNF628 | -0.758976775 | 3.44798E-17 | -0.291378213220378 | 0.513050843609679 | -1 | TRUE | FALSE | 1 | Hahn_only | -0.64 | 0.00008481 | TRUE | TRUE |
| NUP205 | -0.379377187 | 3.49453E-12 | -0.105324709108569 | 0.513050843609679 | -1 | TRUE | FALSE | 1 | Hahn_only | -0.014 | 0.8586 | TRUE | FALSE |
| STK35 | -0.397652711 | 1.37934E-10 | -0.147517877254175 | 0.513050843609679 | -1 | TRUE | FALSE | 1 | Hahn_only | -0.312 | 0.0003217 | TRUE | TRUE |
| TNIP2 | -0.316713662 | 0.0000275873 | -0.142784884842255 | 0.513050843609679 | -1 | TRUE | FALSE | 1 | Hahn_only | -0.033 | 0.7784 | TRUE | FALSE |
| PHLDA1 | 1.901196863 | 2.5272E-13 | 0.42155231163985 | 0.513146180007406 | 1 | TRUE | FALSE | 1 | Hahn_only | 0.972 | 0.005373 | TRUE | TRUE |
| CRBN | 0.163325598 | 0.00061616 | 0.105854202697422 | 0.513088953840185 | 1 | TRUE | FALSE | 1 | Hahn_only | 0.036 | 0.5533 | TRUE | FALSE |
| JAGN1 | -0.389114188 | 8.87688E-15 | -0.193501690448222 | 0.514025475507192 | -1 | TRUE | FALSE | 1 | Hahn_only | | | | FALSE |
| C19orf53 | 0.129751378 | 0.028020837 | 0.119775770505935 | 0.486970805798367 | 1 | TRUE | FALSE | 1 | Hahn_only | | | | FALSE |
| ALKBH3 | -0.374763631 | 0.00000000557833 | -0.159005868560694 | 0.51520303959174 | -1 | TRUE | FALSE | 1 | Hahn_only | 0.22 | 0.0003741 | FALSE | TRUE |
| EHHADH | 0.308412172 | 0.000218283 | 0.135962557573738 | 0.515276558248669 | 1 | TRUE | FALSE | 1 | Hahn_only | 0.086 | 0.4352 | TRUE | FALSE |
| TAF11 | -0.100984434 | 0.024092567 | -0.140827424495064 | 0.491737089897904 | -1 | TRUE | FALSE | 1 | Hahn_only | -0.007 | 0.9241 | TRUE | FALSE |
| PABPN1 | 0.329494467 | 0.0000400844 | 0.152063271226815 | 0.516997669252534 | 1 | TRUE | FALSE | 1 | Hahn_only | -0.185 | 0.01219 | FALSE | TRUE |
| KEAP1 | -0.125247002 | 0.020199844 | -0.118597144350013 | 0.497374746147596 | -1 | TRUE | FALSE | 1 | Hahn_only | -0.284 | 0.000311 | TRUE | TRUE |
| VCAM1 | -0.532757461 | 0.004500901 | -0.417377023610868 | 0.513223596361364 | -1 | TRUE | FALSE | 1 | Hahn_only | 0.783 | 0.02164 | FALSE | TRUE |
| DENND1A | -0.300968111 | 5.77651E-14 | -0.102144827781563 | 0.518651295824265 | -1 | TRUE | FALSE | 1 | Hahn_only | 0.017 | 0.8123 | FALSE | FALSE |
| MED8 | -0.227700631 | 0.0000224768 | -0.121663124773045 | 0.518689417250575 | -1 | TRUE | FALSE | 1 | Hahn_only | -0.087 | 0.4302 | TRUE | FALSE |
| PBX1 | -0.255225934 | 0.0000239918 | -0.0970287721039862 | 0.518728185558434 | -1 | TRUE | FALSE | 1 | Hahn_only | 0.093 | 0.3072 | FALSE | FALSE |
| ANKRD9 | -0.191758924 | 0.029610455 | -0.164106839478444 | 0.48989205454624 | -1 | TRUE | FALSE | 1 | Hahn_only | -0.46 | 0.02129 | TRUE | TRUE |
| COL16A1 | 1.281661838 | 5.55907E-19 | 0.320553733599937 | 0.519866248318029 | 1 | TRUE | FALSE | 1 | Hahn_only | 0.817 | 0.0001199 | TRUE | TRUE |
| KLHL42 | -0.320115079 | 0.00000412047 | -0.170841927268066 | 0.519866248318029 | -1 | TRUE | FALSE | 1 | Hahn_only | -0.334 | 0.0001761 | TRUE | TRUE |
| LAMA5 | -0.218094943 | 0.009210263 | -0.124369013878682 | 0.512870405156067 | -1 | TRUE | FALSE | 1 | Hahn_only | -0.278 | 0.02748 | TRUE | TRUE |

| gene | hahn_logFC | hahn_padj | meyer_logFC | meyer_FDR | direction | sig_hahn | sig_meyer | n_sig_bulk | sig_source | sc_logFC_pseudobulk | sc_adjP_pseudobulk | sc_same_direction | sc_sig_adjP_lt0.05 |
|---|---|---|---|---|---|---|---|---|---|---|---|---|---|
| AC237221.1 | -0.608404976 | 0.028521267 | -1.09592668869336 | 0.493658350639411 | -1 | TRUE | FALSE | 1 | Hahn_only | -0.097 | 0.7619 | TRUE | FALSE |
| PDCD5 | -0.112051715 | 0.035348497 | -0.129837254348481 | 0.486970805798367 | -1 | TRUE | FALSE | 1 | Hahn_only | -0.344 | 0.01928 | TRUE | TRUE |
| SSU72 | -0.258842987 | 0.0000000433789 | -0.0987688263785961 | 0.522405184486503 | -1 | TRUE | FALSE | 1 | Hahn_only | -0.327 | 0.00009745 | TRUE | TRUE |
| MAMDC2 | -1.501920022 | 2.70036E-25 | -0.310387931878406 | 0.523727879147201 | -1 | TRUE | FALSE | 1 | Hahn_only | -0.914 | 0.000004703 | TRUE | TRUE |
| NUP37 | 0.431592204 | 5.45961E-16 | 0.203520968917769 | 0.525139696360537 | 1 | TRUE | FALSE | 1 | Hahn_only | 0.242 | 0.01399 | TRUE | TRUE |
| GFAP | 0.479959173 | 0.005665298 | 0.333206275930023 | 0.519866248318029 | 1 | TRUE | FALSE | 1 | Hahn_only | | | | FALSE |
| MSH6 | -0.168346293 | 0.007543043 | -0.106468652280414 | 0.520246897156863 | -1 | TRUE | FALSE | 1 | Hahn_only | -0.036 | 0.5493 | TRUE | FALSE |
| CECR2 | -0.371376274 | 0.000919915 | -0.122701083802563 | 0.527463087425768 | -1 | TRUE | FALSE | 1 | Hahn_only | -0.439 | 0.00001068 | TRUE | TRUE |
| GRASP | -1.40749739 | 9.57967E-30 | -0.320603588273837 | 0.528537856451782 | -1 | TRUE | FALSE | 1 | Hahn_only | -0.816 | 0.001056 | TRUE | TRUE |
| TSPAN14 | -0.571096603 | 1.20194E-19 | -0.116663307567526 | 0.528562709492379 | -1 | TRUE | FALSE | 1 | Hahn_only | -0.164 | 0.2433 | TRUE | FALSE |
| PNCK | 0.629797746 | 0.0000155335 | 0.338092596624774 | 0.528562709492379 | 1 | TRUE | FALSE | 1 | Hahn_only | 0.696 | 0.00494 | TRUE | TRUE |
| SLC27A4 | -0.535673486 | 3.71964E-20 | -0.159064424258955 | 0.529106015948705 | -1 | TRUE | FALSE | 1 | Hahn_only | -0.203 | 0.02641 | TRUE | TRUE |
| CXCL9 | 1.031666451 | 0.015351725 | 0.705290449676991 | 0.513806360562492 | 1 | TRUE | FALSE | 1 | Hahn_only | | | | FALSE |
| DNPH1 | 0.744157187 | 4.80129E-14 | 0.215135355497988 | 0.529686602899174 | 1 | TRUE | FALSE | 1 | Hahn_only | | | | FALSE |
| COPZ2 | 0.478764707 | 1.92774E-12 | 0.199017140769361 | 0.530444190342749 | 1 | TRUE | FALSE | 1 | Hahn_only | 0.426 | 0.0001226 | TRUE | TRUE |
| CCDC85B | 0.846420193 | 1.2598E-11 | 0.195150765260532 | 0.530444190342749 | 1 | TRUE | FALSE | 1 | Hahn_only | | | | FALSE |
| TUBA8 | 0.358956355 | 0.024928606 | 0.319226579658302 | 0.506178679199272 | 1 | TRUE | FALSE | 1 | Hahn_only | 0.124 | 0.4271 | TRUE | FALSE |
| LINC00205 | 0.367825477 | 0.001714798 | 0.46790753196385 | 0.529422687358402 | 1 | TRUE | FALSE | 1 | Hahn_only | 0.068 | 0.5388 | TRUE | FALSE |
| DPCD | 0.158969772 | 0.018717915 | 0.25103031609314 | 0.514214860840088 | 1 | TRUE | FALSE | 1 | Hahn_only | -0.101 | 0.2089 | FALSE | FALSE |
| PEX19 | 0.116203279 | 0.003594022 | 0.128452778382032 | 0.529422687358402 | 1 | TRUE | FALSE | 1 | Hahn_only | -0.135 | 0.3079 | FALSE | FALSE |
| SLC45A4 | -0.2498687 | 0.00411448 | -0.187409901600091 | 0.529106015948705 | -1 | TRUE | FALSE | 1 | Hahn_only | -0.13 | 0.4168 | TRUE | FALSE |
| BBS2 | 0.463184732 | 1.06123E-13 | 0.116759155195203 | 0.533747596620208 | 1 | TRUE | FALSE | 1 | Hahn_only | 0.471 | 0.0000003884 | TRUE | TRUE |
| BIRC3 | -1.113887605 | 2.40323E-11 | -0.353599262171456 | 0.533944401911778 | -1 | TRUE | FALSE | 1 | Hahn_only | 0.09 | 0.703 | FALSE | FALSE |
| RPH3AL | -0.519014421 | 0.003479715 | -0.242240058198846 | 0.53084499305509 | -1 | TRUE | FALSE | 1 | Hahn_only | -0.208 | 0.1176 | TRUE | FALSE |
| AIF1L | -0.982355008 | 2.04132E-21 | -0.227759893641507 | 0.534450711719355 | -1 | TRUE | FALSE | 1 | Hahn_only | -0.426 | 0.02298 | TRUE | TRUE |
| MEAF6 | 0.157823278 | 0.001631168 | 0.128620317966528 | 0.533747596620208 | 1 | TRUE | FALSE | 1 | Hahn_only | 0.199 | 0.008659 | TRUE | TRUE |
| EOGT | 0.259690572 | 0.021445459 | 0.158305016600346 | 0.514025475507192 | 1 | TRUE | FALSE | 1 | Hahn_only | -0.023 | 0.8898 | FALSE | FALSE |
| PNMA1 | 0.342368188 | 0.00000229726 | 0.208456223763995 | 0.536883861872298 | 1 | TRUE | FALSE | 1 | Hahn_only | | | | FALSE |
| CDC42SE2 | -0.123845541 | 0.007167726 | -0.116014670457663 | 0.529976434668245 | -1 | TRUE | FALSE | 1 | Hahn_only | 0.094 | 0.3163 | FALSE | FALSE |
| CTF1 | 0.928824882 | 5.60448E-34 | 0.179658871813987 | 0.53741165916362 | 1 | TRUE | FALSE | 1 | Hahn_only | 0.769 | 0.00009797 | TRUE | TRUE |
| ZNF30 | 0.785241289 | 9.59197E-17 | 0.284884692295127 | 0.53741165916362 | 1 | TRUE | FALSE | 1 | Hahn_only | 0.662 | 0.000001111 | TRUE | TRUE |
| RIPK1 | -0.319266235 | 0.000000233639 | -0.135057724709422 | 0.53741165916362 | -1 | TRUE | FALSE | 1 | Hahn_only | -0.131 | 0.01353 | TRUE | TRUE |
| HSD11B1L | 0.441291917 | 0.00000645557 | 0.561341941308618 | 0.53741165916362 | 1 | TRUE | FALSE | 1 | Hahn_only | | | | FALSE |
| GLIPR1L2 | 0.65140121 | 0.000023284 | 0.339331177830266 | 0.53741165916362 | 1 | TRUE | FALSE | 1 | Hahn_only | 1.087 | 0.000002577 | TRUE | TRUE |
| FAM149B1 | 0.173346201 | 0.000421807 | 0.142482927209841 | 0.53741165916362 | 1 | TRUE | FALSE | 1 | Hahn_only | 0.438 | 0.000000005564 | TRUE | TRUE |
| FABP5P7 | -0.489146152 | 0.000879524 | -0.64138339165449 | 0.53741165916362 | -1 | TRUE | FALSE | 1 | Hahn_only | | | | FALSE |
| RPS5 | -0.167727696 | 0.00674031 | -0.14057949254787 | 0.531901273736789 | -1 | TRUE | FALSE | 1 | Hahn_only | | | | FALSE |
| SHE | -0.707975995 | 3.23859E-22 | -0.120298322776739 | 0.538855665542011 | -1 | TRUE | FALSE | 1 | Hahn_only | 0.147 | 0.4781 | FALSE | FALSE |
| TTC8 | 0.589621405 | 3.84686E-13 | 0.158392802098228 | 0.538855665542011 | 1 | TRUE | FALSE | 1 | Hahn_only | 0.687 | 0.00000002996 | TRUE | TRUE |
| ASB5 | 0.436482758 | 0.0000991245 | 0.532277551809315 | 0.538855665542011 | 1 | TRUE | FALSE | 1 | Hahn_only | 0.168 | 0.499 | TRUE | FALSE |
| EFCAB2 | 0.429271554 | 0.001972003 | 0.323137212102147 | 0.537007196257981 | 1 | TRUE | FALSE | 1 | Hahn_only | 0.264 | 0.06765 | TRUE | FALSE |
| JADE2 | -0.219240395 | 0.000562003 | -0.120884898268642 | 0.538855665542011 | -1 | TRUE | FALSE | 1 | Hahn_only | 0.107 | 0.1399 | FALSE | FALSE |
| C1orf50 | -0.184975318 | 0.04746095 | -0.523112273462011 | 0.492673002875209 | -1 | TRUE | FALSE | 1 | Hahn_only | 0.085 | 0.2047 | FALSE | FALSE |
| RECQL | 0.361182662 | 0.00000133912 | 0.1116762809443 | 0.54089879995667 | 1 | TRUE | FALSE | 1 | Hahn_only | 0.068 | 0.4612 | TRUE | FALSE |
| ZFP28 | -0.150321025 | 0.01618967 | -0.140140821327135 | 0.525368161809789 | -1 | TRUE | FALSE | 1 | Hahn_only | 0.266 | 0.013 | FALSE | TRUE |
| PTBP1 | -0.287266617 | 0.00000225145 | -0.0995143866354251 | 0.542170035296306 | -1 | TRUE | FALSE | 1 | Hahn_only | -0.199 | 0.05844 | TRUE | FALSE |
| DYNLL1 | 0.25309773 | 0.004303844 | 0.215797136814275 | 0.538855665542011 | 1 | TRUE | FALSE | 1 | Hahn_only | 0.557 | 0.01142 | TRUE | TRUE |
| FAM110B | 0.330285912 | 0.000000221283 | 0.0919458802643155 | 0.543871491645764 | 1 | TRUE | FALSE | 1 | Hahn_only | 0.48 | 0.0001604 | TRUE | TRUE |
| GTPBP6 | -0.19619341 | 0.000519208 | -0.144707135449355 | 0.543356719232534 | -1 | TRUE | FALSE | 1 | Hahn_only | -0.325 | 0.00005213 | TRUE | TRUE |
| ING1 | -0.282645758 | 0.00000790228 | -0.221503187994656 | 0.543960662064964 | -1 | TRUE | FALSE | 1 | Hahn_only | -0.125 | 0.3784 | TRUE | FALSE |
| ACACB | -0.61616555 | 2.35074E-12 | -0.136296803903254 | 0.544050143554364 | -1 | TRUE | FALSE | 1 | Hahn_only | -0.742 | 0.0002878 | TRUE | TRUE |
| ZBTB12 | 1.193467738 | 2.68436E-44 | 0.491951898625752 | 0.544370480064028 | 1 | TRUE | FALSE | 1 | Hahn_only | -0.338 | 0.09802 | FALSE | FALSE |
| PLLP | -0.751808396 | 7.81132E-11 | -0.601178935254614 | 0.544370480064028 | -1 | TRUE | FALSE | 1 | Hahn_only | 0.233 | 0.2092 | FALSE | FALSE |
| NR0B2 | 0.727057784 | 0.0000000495729 | 0.426454904168884 | 0.544370480064028 | 1 | TRUE | FALSE | 1 | Hahn_only | | | | FALSE |
| ADA | -0.262296707 | 0.028738282 | -0.261257236034838 | 0.516259471965985 | -1 | TRUE | FALSE | 1 | Hahn_only | -0.473 | 0.01354 | TRUE | TRUE |
| ALDH4A1 | 0.322556494 | 0.000702543 | 0.230331426787955 | 0.544370480064028 | 1 | TRUE | FALSE | 1 | Hahn_only | -0.093 | 0.5147 | FALSE | FALSE |

| gene | hahn_logFC | hahn_padj | meyer_logFC | meyer_FDR | direction | sig_hahn | sig_meyer | n_sig_bulk | sig_source | sc_logFC_pseudobulk | sc_adjP_pseudobulk | sc_same_direction | sc_sig_adjP_lt0.05 |
|---|---|---|---|---|---|---|---|---|---|---|---|---|---|
| ZNF641 | -0.134382736 | 0.008281564 | -0.105542825216368 | 0.537007196257981 | -1 | TRUE | FALSE | 1 | Hahn_only | -0.029 | 0.771 | TRUE | FALSE |
| STAT4 | 0.881482307 | 0.002168364 | 0.625557884517523 | 0.544050143554364 | 1 | TRUE | FALSE | 1 | Hahn_only | 0.38 | 0.02895 | TRUE | TRUE |
| UBL4A | -0.134889818 | 0.002479924 | -0.133626928689489 | 0.544370480064028 | -1 | TRUE | FALSE | 1 | Hahn_only | | | | FALSE |
| DAGLA | -0.242322318 | 0.032196895 | -0.234509161624824 | 0.515045110235816 | -1 | TRUE | FALSE | 1 | Hahn_only | 0.241 | 0.1216 | FALSE | FALSE |
| AC027307.2 | 0.236409642 | 0.024449563 | 0.539588847406568 | 0.522828365683938 | 1 | TRUE | FALSE | 1 | Hahn_only | | | | FALSE |
| CSF1 | -0.361987891 | 0.000251331 | -0.166007319792894 | 0.547177683730886 | -1 | TRUE | FALSE | 1 | Hahn_only | -0.426 | 0.007642 | TRUE | TRUE |
| AL390728.6 | 0.701056396 | 0.00000000322203 | 0.420451738776001 | 0.548043689870489 | 1 | TRUE | FALSE | 1 | Hahn_only | 0.332 | 0.05656 | TRUE | FALSE |
| KLF13 | -0.728553579 | 2.6394E-26 | -0.100158656282948 | 0.548253850939036 | -1 | TRUE | FALSE | 1 | Hahn_only | -0.829 | 0.0000007888 | TRUE | TRUE |
| LIN7B | 0.399725941 | 0.00000396585 | 0.176722904853718 | 0.548583042097981 | 1 | TRUE | FALSE | 1 | Hahn_only | 0.068 | 0.6312 | TRUE | FALSE |
| RGMB | -0.150640746 | 0.009158124 | -0.132113319618726 | 0.539497952961664 | -1 | TRUE | FALSE | 1 | Hahn_only | 0.341 | 0.1891 | FALSE | FALSE |
| SETD1A | -0.372506737 | 8.32869E-12 | -0.112220379507448 | 0.549132025873324 | -1 | TRUE | FALSE | 1 | Hahn_only | -0.241 | 0.0002392 | TRUE | TRUE |
| TBC1D25 | -0.191154601 | 0.000307692 | -0.122069148504117 | 0.549132025873324 | -1 | TRUE | FALSE | 1 | Hahn_only | -0.187 | 0.00262 | TRUE | TRUE |
| INPP1 | -0.235595113 | 0.001073897 | -0.155384491354289 | 0.549341051877172 | -1 | TRUE | FALSE | 1 | Hahn_only | 0.182 | 0.3117 | FALSE | FALSE |
| APLP1 | 0.567492651 | 0.0000760654 | 0.439771032429093 | 0.550659903008493 | 1 | TRUE | FALSE | 1 | Hahn_only | | | | FALSE |
| MRPL34 | -0.342956702 | 0.0000626469 | -0.186105585455851 | 0.551206751520264 | -1 | TRUE | FALSE | 1 | Hahn_only | -0.94 | 0.00831 | TRUE | TRUE |
| TMEM14C | 0.208775854 | 0.00000647711 | 0.112231797005174 | 0.551453222749146 | 1 | TRUE | FALSE | 1 | Hahn_only | 0.166 | 0.4324 | TRUE | FALSE |
| GALNT15 | -2.395966529 | 1.50971E-38 | -0.574470843316578 | 0.551828264353463 | -1 | TRUE | FALSE | 1 | Hahn_only | -2.297 | 3.147E-10 | TRUE | TRUE |
| TBC1D17 | 0.23981226 | 0.00000180375 | 0.18942797126845 | 0.551828264353463 | 1 | TRUE | FALSE | 1 | Hahn_only | 0.184 | 0.0341 | TRUE | TRUE |
| TLE1 | -0.292738694 | 0.0000985344 | -0.159741634629783 | 0.551828264353463 | -1 | TRUE | FALSE | 1 | Hahn_only | -0.071 | 0.6361 | TRUE | FALSE |
| RANBP17 | 0.350154094 | 0.034057389 | 0.281409472942054 | 0.518651295824265 | 1 | TRUE | FALSE | 1 | Hahn_only | 0.129 | 0.3848 | TRUE | FALSE |
| GTF3A | -0.379440154 | 1.08935E-11 | -0.114642813833477 | 0.552721489487601 | -1 | TRUE | FALSE | 1 | Hahn_only | -0.193 | 0.07662 | TRUE | FALSE |
| EPB41 | 0.20595522 | 0.006088883 | 0.084315655634986 | 0.549132025873324 | 1 | TRUE | FALSE | 1 | Hahn_only | 0.1 | 0.4717 | TRUE | FALSE |
| LGR4 | -0.612854804 | 0.00000577215 | -0.179895829364517 | 0.555907945901331 | -1 | TRUE | FALSE | 1 | Hahn_only | -0.533 | 0.0001464 | TRUE | TRUE |
| EFR3A | 0.053957763 | 0.463368944 | 0.205959848269368 | 0.0937710432780306 | 1 | FALSE | TRUE | 1 | Meyer_only | 0.046 | 0.2655 | TRUE | FALSE |
| TPPP | -0.539992397 | 0.000159141 | -0.232798598664093 | 0.557007647844699 | -1 | TRUE | FALSE | 1 | Hahn_only | 0.041 | 0.8225 | FALSE | FALSE |
| LRP5L | 0.503055906 | 0.000547076 | 0.259787231508977 | 0.557007647844699 | 1 | TRUE | FALSE | 1 | Hahn_only | -0.135 | 0.2013 | FALSE | FALSE |
| MCFD2 | -0.64256548 | 4.71249E-30 | -0.0884287960464463 | 0.557855827959382 | -1 | TRUE | FALSE | 1 | Hahn_only | -0.42 | 0.000006663 | TRUE | TRUE |
| VDAC3 | 0.205972626 | 0.000000224227 | 0.0965198815303847 | 0.558252596962126 | 1 | TRUE | FALSE | 1 | Hahn_only | 0.122 | 0.1901 | TRUE | FALSE |
| THAP10 | 0.249911524 | 0.003851964 | 0.315763700413403 | 0.554476722032909 | 1 | TRUE | FALSE | 1 | Hahn_only | 0.174 | 0.5033 | TRUE | FALSE |
| MARCO | -2.606864051 | 3.67516E-10 | -1.36953139998209 | 0.558518727495695 | -1 | TRUE | FALSE | 1 | Hahn_only | -2.036 | 0.00002471 | TRUE | TRUE |
| CERCAM | 0.543303659 | 0.0000197261 | 0.413905434240132 | 0.558868802199561 | 1 | TRUE | FALSE | 1 | Hahn_only | 0.322 | 0.1254 | TRUE | FALSE |
| AC011497.2 | -0.436039986 | 0.00102628 | -0.354140030458066 | 0.557969270906003 | -1 | TRUE | FALSE | 1 | Hahn_only | | | | FALSE |
| METTL11B | 0.434656681 | 0.0000881273 | 0.401897004976622 | 0.559701890955877 | 1 | TRUE | FALSE | 1 | Hahn_only | 1.154 | 0.00004693 | TRUE | TRUE |
| GPR161 | -0.433765365 | 0.0000198579 | -0.178858834036647 | 0.560811401612174 | -1 | TRUE | FALSE | 1 | Hahn_only | 0.207 | 0.07062 | FALSE | FALSE |
| ARHGAP6 | -0.476652666 | 0.000000739942 | -0.219464562575584 | 0.561445254304783 | -1 | TRUE | FALSE | 1 | Hahn_only | -0.118 | 0.4669 | TRUE | FALSE |
| AL356599.1 | 0.631305766 | 0.00000000115518 | 0.227981660896606 | 0.561589890720478 | 1 | TRUE | FALSE | 1 | Hahn_only | 0.189 | 0.00533 | TRUE | TRUE |
| BAIAP2 | -0.777368624 | 3.27241E-11 | -0.271813289702049 | 0.562020316598076 | -1 | TRUE | FALSE | 1 | Hahn_only | -0.464 | 0.001496 | TRUE | TRUE |
| MED11 | 0.159257774 | 0.01130474 | 0.196259700880949 | 0.551100868975686 | 1 | TRUE | FALSE | 1 | Hahn_only | -0.081 | 0.5095 | FALSE | FALSE |
| CCDC90B | 0.256080268 | 0.000040433 | 0.10322146556617 | 0.562366071457735 | 1 | TRUE | FALSE | 1 | Hahn_only | 0.301 | 0.0001032 | TRUE | TRUE |
| COL24A1 | 1.533470053 | 5.83165E-10 | 0.439462902680842 | 0.563090334808424 | 1 | TRUE | FALSE | 1 | Hahn_only | 0.616 | 0.02732 | TRUE | TRUE |
| PCDHGA4 | -0.327746141 | 0.015253936 | -0.163776469636906 | 0.549132025873324 | -1 | TRUE | FALSE | 1 | Hahn_only | | | | FALSE |
| POLI | 0.345436595 | 0.000000164562 | 0.10688199735052 | 0.564451161120128 | 1 | TRUE | FALSE | 1 | Hahn_only | 0.261 | 0.0009921 | TRUE | TRUE |
| KLHL6 | 0.418681746 | 0.031339146 | 0.375496805776635 | 0.533747596620208 | 1 | TRUE | FALSE | 1 | Hahn_only | 0.184 | 0.4023 | TRUE | FALSE |
| PDGFRB | -0.534760907 | 1.33462E-12 | -0.171954967312594 | 0.56561020686644 | -1 | TRUE | FALSE | 1 | Hahn_only | -0.293 | 0.07433 | TRUE | FALSE |
| TNFRSF1B | -0.349404763 | 0.000483462 | -0.168116802943326 | 0.565615504424314 | -1 | TRUE | FALSE | 1 | Hahn_only | 0.002 | 0.9933 | FALSE | FALSE |
| RASSF9 | 0.301449811 | 0.00493762 | 0.204729306095903 | 0.561384532696707 | 1 | TRUE | FALSE | 1 | Hahn_only | 0.41 | 0.005202 | TRUE | TRUE |
| HPN | 1.452387381 | 8.43024E-24 | 0.240569933441055 | 0.566355557365493 | 1 | TRUE | FALSE | 1 | Hahn_only | 0.501 | 0.006971 | TRUE | TRUE |
| SLC6A13 | 0.576524725 | 0.000901822 | 0.317652519375839 | 0.565615504424314 | 1 | TRUE | FALSE | 1 | Hahn_only | 0.181 | 0.4595 | TRUE | FALSE |
| LENG8-AS1 | 0.66615771 | 0.0000792154 | 0.220637624260303 | 0.567213840469489 | 1 | TRUE | FALSE | 1 | Hahn_only | -0.041 | 0.5957 | FALSE | FALSE |
| CLEC11A | 1.015508754 | 5.93793E-12 | 0.429279149571943 | 0.567609230824518 | 1 | TRUE | FALSE | 1 | Hahn_only | 1.012 | 0.0001586 | TRUE | TRUE |
| AOX1 | -3.181687503 | 3.09664E-48 | -0.669092408599267 | 0.567807843346297 | -1 | TRUE | FALSE | 1 | Hahn_only | -3.002 | 3.903E-12 | TRUE | TRUE |
| AP3M2 | 0.74053713 | 1.6972E-20 | 0.155231580906684 | 0.568067325379719 | 1 | TRUE | FALSE | 1 | Hahn_only | 0.253 | 0.01395 | TRUE | TRUE |
| PPM1J | 0.660043322 | 0.0000000011712 | 0.456099622187419 | 0.568801428710296 | 1 | TRUE | FALSE | 1 | Hahn_only | | | | FALSE |
| PTPN23 | -0.110946783 | 0.022382785 | -0.10708254974967 | 0.546503177957375 | -1 | TRUE | FALSE | 1 | Hahn_only | -0.063 | 0.3706 | TRUE | FALSE |
| COL4A4 | -0.468170946 | 0.000898902 | -0.213507794947959 | 0.568036865929816 | -1 | TRUE | FALSE | 1 | Hahn_only | -0.75 | 0.0009063 | TRUE | TRUE |
| PPP2R2A | 0.107958073 | 0.010232014 | 0.0881899486055169 | 0.559871437917408 | 1 | TRUE | FALSE | 1 | Hahn_only | 0.001 | 0.988 | TRUE | FALSE |

| gene | hahn_logFC | hahn_padj | meyer_logFC | meyer_FDR | direction | sig_hahn | sig_meyer | n_sig_bulk | sig_source | sc_logFC_pseudobulk | sc_adjP_pseudobulk | sc_same_direction | sc_sig_adjP_lt0.05 |
|---|---|---|---|---|---|---|---|---|---|---|---|---|---|
| FKBPL | -0.380245633 | 0.0000223597 | -0.445628057364376 | 0.57017433121815 | -1 | TRUE | FALSE | 1 | Hahn_only | | | | FALSE |
| STAG2 | -0.293947469 | 0.00000244358 | -0.0735411305739083 | 0.570239407755477 | -1 | TRUE | FALSE | 1 | Hahn_only | -0.115 | 0.01629 | TRUE | TRUE |
| APCDD1 | -0.568106516 | 0.000139763 | -0.207951995752246 | 0.57017433121815 | -1 | TRUE | FALSE | 1 | Hahn_only | -0.395 | 0.07654 | TRUE | FALSE |
| B3GNT7 | -1.04150628 | 0.000000869548 | -0.380905442146901 | 0.570416619264191 | -1 | TRUE | FALSE | 1 | Hahn_only | | | | FALSE |
| ZNF394 | -0.168397449 | 0.003888404 | -0.120539092182459 | 0.569029055097517 | -1 | TRUE | FALSE | 1 | Hahn_only | -0.109 | 0.09993 | TRUE | FALSE |
| CMPK2 | 0.341255548 | 0.011061718 | 0.330153893840078 | 0.562389295425762 | 1 | TRUE | FALSE | 1 | Hahn_only | 0.648 | 0.00507 | TRUE | TRUE |
| RPL3 | -0.386737405 | 0.00000427646 | -0.210486621173348 | 0.573975268433527 | -1 | TRUE | FALSE | 1 | Hahn_only | | | | FALSE |
| COMMD3 | 0.327442875 | 0.00000399464 | 0.282897861663508 | 0.57435705178518 | 1 | TRUE | FALSE | 1 | Hahn_only | 0.087 | 0.411 | TRUE | FALSE |
| TGFBR3 | -0.800362093 | 1.748E-10 | -0.198701615059436 | 0.574553774257374 | -1 | TRUE | FALSE | 1 | Hahn_only | -0.942 | 0.0000001436 | TRUE | TRUE |
| MPST | -0.221391773 | 0.001141658 | -0.128579729029344 | 0.57357187319471 | -1 | TRUE | FALSE | 1 | Hahn_only | -0.524 | 0.0006535 | TRUE | TRUE |
| KLF6 | -0.316752155 | 0.000386022 | -0.195867786105747 | 0.57435705178518 | -1 | TRUE | FALSE | 1 | Hahn_only | -0.312 | 0.0595 | TRUE | FALSE |
| NDUFV3 | 0.167273324 | 0.000535626 | 0.10985622699498 | 0.575396931338937 | 1 | TRUE | FALSE | 1 | Hahn_only | 0.046 | 0.5994 | TRUE | FALSE |
| MME | 0.479812008 | 0.00613371 | 0.267210403568936 | 0.570239407755477 | 1 | TRUE | FALSE | 1 | Hahn_only | 0.316 | 0.4129 | TRUE | FALSE |
| HEATR5B | -0.242747443 | 0.00127557 | -0.0959674735334897 | 0.575147563022922 | -1 | TRUE | FALSE | 1 | Hahn_only | 0.057 | 0.4622 | FALSE | FALSE |
| ISCA1 | -0.198494132 | 0.0000383721 | -0.134288922350986 | 0.576455336951344 | -1 | TRUE | FALSE | 1 | Hahn_only | -0.207 | 0.06593 | TRUE | FALSE |
| ALDH18A1 | 0.283619601 | 0.000000787955 | 0.180848054836146 | 0.576542864356494 | 1 | TRUE | FALSE | 1 | Hahn_only | 0.081 | 0.6003 | TRUE | FALSE |
| RAB22A | -0.202214337 | 0.00000000720277 | -0.0947075245004794 | 0.576941334520372 | -1 | TRUE | FALSE | 1 | Hahn_only | -0.126 | 0.03011 | TRUE | TRUE |
| GFM2 | 0.222709104 | 0.0000112048 | 0.0959913366931948 | 0.577035673020788 | 1 | TRUE | FALSE | 1 | Hahn_only | 0.093 | 0.08342 | TRUE | FALSE |
| WDR83OS | 0.327662621 | 0.00000000974636 | 0.257728756191734 | 0.578194975583678 | 1 | TRUE | FALSE | 1 | Hahn_only | | | | FALSE |
| EVC2 | -0.590112123 | 0.00000491117 | -0.288643486572301 | 0.578311613221745 | -1 | TRUE | FALSE | 1 | Hahn_only | -0.313 | 0.06678 | TRUE | FALSE |
| PPP1R1C | 0.913922898 | 1.73055E-17 | 0.167563365856838 | 0.578323214214198 | 1 | TRUE | FALSE | 1 | Hahn_only | 0.21 | 0.4098 | TRUE | FALSE |
| BCAT1 | -1.345768868 | 2.08149E-13 | -0.327560927475763 | 0.579097938080849 | -1 | TRUE | FALSE | 1 | Hahn_only | -0.432 | 0.0323 | TRUE | TRUE |
| SLC44A3 | 0.745507949 | 0.0000222826 | 0.500923486900842 | 0.579097938080849 | 1 | TRUE | FALSE | 1 | Hahn_only | 0.564 | 0.03075 | TRUE | TRUE |
| FUNDC2 | -0.200863657 | 0.000665077 | -0.092484955113701 | 0.578992718689108 | -1 | TRUE | FALSE | 1 | Hahn_only | -0.477 | 0.0007676 | TRUE | TRUE |
| PPIE | 0.232070924 | 0.00000000955043 | 0.141598272992249 | 0.57995161354024 | 1 | TRUE | FALSE | 1 | Hahn_only | -0.126 | 0.1832 | FALSE | FALSE |
| TAGLN2 | -0.384887962 | 0.000870377 | -0.171362233250976 | 0.579097938080849 | -1 | TRUE | FALSE | 1 | Hahn_only | -0.581 | 0.027 | TRUE | TRUE |
| TNNI3 | 0.553553702 | 0.00000272936 | 0.2516151866723 | 0.57998361471726 | 1 | TRUE | FALSE | 1 | Hahn_only | 0.237 | 0.3937 | TRUE | FALSE |
| AC083862.2 | -0.82887535 | 0.00000995573 | -0.359544370864233 | 0.57998361471726 | -1 | TRUE | FALSE | 1 | Hahn_only | | | | FALSE |
| TNNI1 | 1.530361671 | 0.000110977 | 0.629521884809159 | 0.580264856032313 | 1 | TRUE | FALSE | 1 | Hahn_only | 1.729 | 0.0009381 | TRUE | TRUE |
| PARP3 | 0.237172288 | 0.01040464 | 0.173520802055365 | 0.57009488866065 | 1 | TRUE | FALSE | 1 | Hahn_only | 0.258 | 0.1708 | TRUE | FALSE |
| KIAA1324L | -0.204226825 | 0.026407469 | -0.161964109536738 | 0.554496827501097 | -1 | TRUE | FALSE | 1 | Hahn_only | 0.29 | 0.1053 | FALSE | FALSE |
| PCDHGA10 | -0.228734104 | 0.038295025 | -0.147761985208696 | 0.543356719232534 | -1 | TRUE | FALSE | 1 | Hahn_only | | | | FALSE |
| DCTN6 | 0.283074356 | 0.00000688174 | 0.100012029938299 | 0.582144959226894 | 1 | TRUE | FALSE | 1 | Hahn_only | -0.053 | 0.5689 | FALSE | FALSE |
| RTL5 | 0.309393539 | 0.000753614 | 0.162129665847708 | 0.581444174204564 | 1 | TRUE | FALSE | 1 | Hahn_only | 0.457 | 0.06699 | TRUE | FALSE |
| RFK | -0.196525225 | 0.007367055 | -0.140994643849806 | 0.575147563022922 | -1 | TRUE | FALSE | 1 | Hahn_only | -0.216 | 0.4203 | TRUE | FALSE |
| TCF7 | 0.628645285 | 0.000542114 | 0.428711587995116 | 0.582144959226894 | 1 | TRUE | FALSE | 1 | Hahn_only | -0.279 | 0.0004884 | FALSE | TRUE |
| MAGED1 | 0.266779603 | 0.000000553655 | 0.108955478765002 | 0.582940189351297 | 1 | TRUE | FALSE | 1 | Hahn_only | 0.161 | 0.09182 | TRUE | FALSE |
| EIF2B5 | -0.123761419 | 0.000130915 | -0.0774844046209821 | 0.582940189351297 | -1 | TRUE | FALSE | 1 | Hahn_only | -0.194 | 0.00394 | TRUE | TRUE |
| RPS6KA5 | -0.352567275 | 0.007591316 | -0.169479394397892 | 0.575866856013178 | -1 | TRUE | FALSE | 1 | Hahn_only | | | | FALSE |
| LYVE1 | -2.551859369 | 1.29215E-27 | -0.466096928948607 | 0.584881354811708 | -1 | TRUE | FALSE | 1 | Hahn_only | -1.204 | 0.00003174 | TRUE | TRUE |
| CST3 | -0.198335403 | 0.036076042 | -0.144255764274876 | 0.549132025873324 | -1 | TRUE | FALSE | 1 | Hahn_only | -0.154 | 0.4468 | TRUE | FALSE |
| SGPP2 | -2.25274448 | 2.82495E-12 | -0.307593135058129 | 0.586246916245669 | -1 | TRUE | FALSE | 1 | Hahn_only | -1.178 | 0.006688 | TRUE | TRUE |
| ADCK2 | -0.330958865 | 0.00000648075 | -0.189620828449104 | 0.586246916245669 | -1 | TRUE | FALSE | 1 | Hahn_only | -0.194 | 0.174 | TRUE | FALSE |
| PRPF8 | -0.336097034 | 6.99955E-11 | -0.0606994177890169 | 0.586349939707657 | -1 | TRUE | FALSE | 1 | Hahn_only | -0.001 | 0.9917 | TRUE | FALSE |
| MT-TS1 | -0.729556245 | 0.0000985344 | -0.352819808531228 | 0.586528997999823 | -1 | TRUE | FALSE | 1 | Hahn_only | | | | FALSE |
| GAS2 | 0.595888154 | 0.00000000670535 | 0.191893231584123 | 0.587071810340978 | 1 | TRUE | FALSE | 1 | Hahn_only | 0.183 | 0.4019 | TRUE | FALSE |
| DHX37 | -0.692588242 | 5.85518E-28 | -0.143099817038859 | 0.587522872664154 | -1 | TRUE | FALSE | 1 | Hahn_only | -0.44 | 0.000168 | TRUE | TRUE |
| HCFC1 | -0.325354698 | 0.00000001177 | -0.0749459782870349 | 0.5879993452703 | -1 | TRUE | FALSE | 1 | Hahn_only | -0.411 | 0.001767 | TRUE | TRUE |
| BLOC1S5 | 0.236091466 | 0.000000703103 | 0.159236908109966 | 0.5879993452703 | 1 | TRUE | FALSE | 1 | Hahn_only | 0.087 | 0.1722 | TRUE | FALSE |
| WBP1 | 0.924430219 | 9.7921E-14 | 0.284557666068139 | 0.588285419507717 | 1 | TRUE | FALSE | 1 | Hahn_only | 0.331 | 0.01015 | TRUE | TRUE |
| CLEC10A | -0.610554158 | 0.010059193 | -0.477280849330283 | 0.578311613221745 | -1 | TRUE | FALSE | 1 | Hahn_only | -0.171 | 0.6062 | TRUE | FALSE |
| FBXO4 | 0.261570847 | 0.00069058 | 0.185193409867024 | 0.5879993452703 | 1 | TRUE | FALSE | 1 | Hahn_only | -0.298 | 0.0005191 | FALSE | TRUE |
| RFC4 | 0.172995698 | 0.003570307 | 0.205638533011972 | 0.585191671521135 | 1 | TRUE | FALSE | 1 | Hahn_only | 0.275 | 0.01911 | TRUE | TRUE |
| GBP1 | 0.885627547 | 1.16098E-10 | 0.186281657142519 | 0.588801854734364 | 1 | TRUE | FALSE | 1 | Hahn_only | 0.854 | 0.0001339 | TRUE | TRUE |
| UNC13B | -0.473032708 | 3.4251E-21 | -0.0774977641790481 | 0.589329239432027 | -1 | TRUE | FALSE | 1 | Hahn_only | -0.161 | 0.01691 | TRUE | TRUE |
| TTC30B | 0.351015645 | 0.000646228 | 0.249268626109595 | 0.58899677682681 | 1 | TRUE | FALSE | 1 | Hahn_only | | | | FALSE |

| gene | hahn_logFC | hahn_padj | meyer_logFC | meyer_FDR | direction | sig_hahn | sig_meyer | n_sig_bulk | sig_source | sc_logFC_pseudobulk | sc_adjP_pseudobulk | sc_same_direction | sc_sig_adjP_lt0.05 |
|---|---|---|---|---|---|---|---|---|---|---|---|---|---|
| ACOT1 | 0.439497532 | 0.013365448 | 0.339563085441482 | 0.576542864356494 | 1 | TRUE | FALSE | 1 | Hahn_only | 0.271 | 0.2422 | TRUE | FALSE |
| KLF12 | -0.162535848 | 0.032353733 | -0.113423244419826 | 0.558246143950343 | -1 | TRUE | FALSE | 1 | Hahn_only | 0.34 | 0.00003704 | FALSE | TRUE |
| IRX4 | -0.211329808 | 0.03984954 | -0.197207286665745 | 0.551623499432243 | -1 | TRUE | FALSE | 1 | Hahn_only | -0.589 | 0.005336 | TRUE | TRUE |
| SHTN1 | -0.381842989 | 0.001940331 | -0.254797843094337 | 0.58965453389423 | -1 | TRUE | FALSE | 1 | Hahn_only | -0.322 | 0.003046 | TRUE | TRUE |
| MLPH | -0.466567865 | 0.007976572 | -0.224264073610016 | 0.584118841442391 | -1 | TRUE | FALSE | 1 | Hahn_only | -0.058 | 0.8359 | TRUE | FALSE |
| C1orf116 | 1.145152608 | 0.0000156397 | 0.496194926732105 | 0.592560999235742 | 1 | TRUE | FALSE | 1 | Hahn_only | | | | FALSE |
| RABL3 | 0.145401435 | 0.016934409 | 0.11990047175569 | 0.575730865468138 | 1 | TRUE | FALSE | 1 | Hahn_only | -0.026 | 0.8001 | FALSE | FALSE |
| AGAP1 | -0.476382629 | 1.2242E-14 | -0.10165675958559 | 0.592821187928886 | -1 | TRUE | FALSE | 1 | Hahn_only | 0.12 | 0.1211 | FALSE | FALSE |
| KLHL26 | -0.23714124 | 0.0000471084 | -0.201824526922976 | 0.592828570979198 | -1 | TRUE | FALSE | 1 | Hahn_only | -0.59 | 0.000003641 | TRUE | TRUE |
| LZTS3 | -0.61113661 | 1.93647E-11 | -0.130154175171348 | 0.593228832917497 | -1 | TRUE | FALSE | 1 | Hahn_only | -0.116 | 0.3775 | TRUE | FALSE |
| ACSL1 | -0.731022962 | 3.0379E-11 | -0.184741593206899 | 0.593418560628319 | -1 | TRUE | FALSE | 1 | Hahn_only | -1.265 | 0.000002739 | TRUE | TRUE |
| DGKE | 0.477130385 | 0.00000257453 | 0.158670119659436 | 0.59351629453283 | 1 | TRUE | FALSE | 1 | Hahn_only | 0.537 | 0.002442 | TRUE | TRUE |
| SORBS3 | -0.128170968 | 0.018632327 | -0.122718305512476 | 0.574950653438487 | -1 | TRUE | FALSE | 1 | Hahn_only | -0.221 | 0.04831 | TRUE | TRUE |
| AP005329.3 | -1.089679425 | 5.50351E-16 | -0.556813205166326 | 0.593898514683832 | -1 | TRUE | FALSE | 1 | Hahn_only | -0.375 | 0.09208 | TRUE | FALSE |
| EPHB6 | -0.945002513 | 1.09467E-11 | -0.602196177064198 | 0.594016632815709 | -1 | TRUE | FALSE | 1 | Hahn_only | -0.814 | 0.0001701 | TRUE | TRUE |
| SOX17 | -1.041938911 | 1.10031E-10 | -0.32662114993092 | 0.594460393954723 | -1 | TRUE | FALSE | 1 | Hahn_only | -0.925 | 0.008189 | TRUE | TRUE |
| TJAP1 | 0.296242241 | 0.00000216787 | 0.0995984275225594 | 0.595661944593812 | 1 | TRUE | FALSE | 1 | Hahn_only | -0.117 | 0.0292 | FALSE | TRUE |
| STEAP4 | -1.552959892 | 5.45764E-26 | -0.261797107275086 | 0.596058231579241 | -1 | TRUE | FALSE | 1 | Hahn_only | -0.913 | 0.00003475 | TRUE | TRUE |
| SERPINF1 | -0.809412498 | 0.0000000201285 | -0.233189888947425 | 0.596058231579241 | -1 | TRUE | FALSE | 1 | Hahn_only | -0.955 | 0.000003523 | TRUE | TRUE |
| FAM229B | -0.155178029 | 0.026144595 | -0.157315385076444 | 0.570514944018855 | -1 | TRUE | FALSE | 1 | Hahn_only | 0.093 | 0.3958 | FALSE | FALSE |
| PRDM1 | 0.600296155 | 0.002225091 | 0.32762453662651 | 0.595661944593812 | 1 | TRUE | FALSE | 1 | Hahn_only | 0.566 | 0.009635 | TRUE | TRUE |
| SLC37A1 | 0.319383513 | 0.0000140335 | 0.198728678871183 | 0.598205961195797 | 1 | TRUE | FALSE | 1 | Hahn_only | 0.359 | 0.00001242 | TRUE | TRUE |
| TNKS1BP1 | -0.578462828 | 1.78599E-20 | -0.120891299697095 | 0.59843174156406 | -1 | TRUE | FALSE | 1 | Hahn_only | -0.606 | 0.00004947 | TRUE | TRUE |
| ENO1 | -0.387104674 | 0.000025874 | -0.13761468415753 | 0.59900371802109 | -1 | TRUE | FALSE | 1 | Hahn_only | -0.968 | 0.000001423 | TRUE | TRUE |
| SSR2 | -0.14855703 | 0.003689713 | -0.130794831910878 | 0.595661944593812 | -1 | TRUE | FALSE | 1 | Hahn_only | -0.159 | 0.2524 | TRUE | FALSE |
| LEPROTL1 | 0.156841773 | 0.005456105 | 0.115067561157402 | 0.593898514683832 | 1 | TRUE | FALSE | 1 | Hahn_only | 0.704 | 0.00001387 | TRUE | TRUE |
| ATN1 | -0.340726256 | 2.48839E-10 | -0.0917512822909777 | 0.599443364008345 | -1 | TRUE | FALSE | 1 | Hahn_only | -0.229 | 0.001478 | TRUE | TRUE |
| CDK5RAP2 | -0.424129691 | 2.76706E-13 | -0.0611672929313967 | 0.601162694530389 | -1 | TRUE | FALSE | 1 | Hahn_only | -0.088 | 0.1371 | TRUE | FALSE |
| PUF60 | -0.082036967 | 0.041409484 | -0.0807032777604996 | 0.560307256959569 | -1 | TRUE | FALSE | 1 | Hahn_only | 0.306 | 0.3012 | FALSE | FALSE |
| PELI2 | -0.339521185 | 0.004356349 | -0.239822313386752 | 0.597497852089788 | -1 | TRUE | FALSE | 1 | Hahn_only | 0.005 | 0.9808 | FALSE | FALSE |
| PTMA | -0.2523524 | 0.00053032 | -0.113466655807571 | 0.601614982434811 | -1 | TRUE | FALSE | 1 | Hahn_only | -0.553 | 0.00238 | TRUE | TRUE |
| IFI44L | 1.756136491 | 1.9188E-23 | 0.337663756626492 | 0.602535712885852 | 1 | TRUE | FALSE | 1 | Hahn_only | 1.427 | 0.000001039 | TRUE | TRUE |
| MSS51 | 1.14930018 | 0.0000000728261 | 0.303454449103919 | 0.602535712885852 | 1 | TRUE | FALSE | 1 | Hahn_only | 0.17 | 0.05905 | TRUE | FALSE |
| RPS27L | 0.46467255 | 0.0000000307521 | 0.124453570680761 | 0.60264597721021 | 1 | TRUE | FALSE | 1 | Hahn_only | | | | FALSE |
| TBC1D12 | -0.188931865 | 0.000589514 | -0.150646158842497 | 0.602152417066799 | -1 | TRUE | FALSE | 1 | Hahn_only | 0.164 | 0.05412 | FALSE | FALSE |
| PDE1C | 0.405791158 | 0.0000000158264 | 0.101333809901796 | 0.6032409104337 | 1 | TRUE | FALSE | 1 | Hahn_only | 0.354 | 0.008048 | TRUE | TRUE |
| WDR81 | -0.356118706 | 0.00000000319118 | -0.115210881221092 | 0.604341646358283 | -1 | TRUE | FALSE | 1 | Hahn_only | -0.471 | 0.000001493 | TRUE | TRUE |
| IFT22 | 0.336063077 | 0.00000000123697 | 0.150227398122091 | 0.604642746057638 | 1 | TRUE | FALSE | 1 | Hahn_only | 0.369 | 0.007528 | TRUE | TRUE |
| EIF3B | -0.326183574 | 3.03351E-20 | -0.0694919983416734 | 0.605215809142236 | -1 | TRUE | FALSE | 1 | Hahn_only | -0.293 | 0.00002482 | TRUE | TRUE |
| IL15RA | -1.047861914 | 1.75559E-21 | -0.286644353451096 | 0.605215809142236 | -1 | TRUE | FALSE | 1 | Hahn_only | -0.935 | 0.0000006616 | TRUE | TRUE |
| EDA | -0.62067059 | 0.00000000342502 | -0.143824229046321 | 0.605215809142236 | -1 | TRUE | FALSE | 1 | Hahn_only | -0.066 | 0.5914 | TRUE | FALSE |
| NMNAT1 | 0.280024585 | 0.000000209755 | 0.0969596230317536 | 0.605215809142236 | 1 | TRUE | FALSE | 1 | Hahn_only | 0.093 | 0.3299 | TRUE | FALSE |
| IPO8 | -0.204458986 | 0.00000104115 | -0.0698459062362104 | 0.605215809142236 | -1 | TRUE | FALSE | 1 | Hahn_only | -0.042 | 0.4205 | TRUE | FALSE |
| NAPA | -0.177744875 | 0.00000565724 | -0.0893374121754087 | 0.605215809142236 | -1 | TRUE | FALSE | 1 | Hahn_only | -0.267 | 0.0005839 | TRUE | TRUE |
| TUBE1 | 0.180145037 | 0.047198728 | 0.126502434518301 | 0.558282409610438 | 1 | TRUE | FALSE | 1 | Hahn_only | 0.037 | 0.8318 | TRUE | FALSE |
| CYP4B1 | -2.698519045 | 3.88031E-24 | -0.509273151247453 | 0.605990899975135 | -1 | TRUE | FALSE | 1 | Hahn_only | -2.019 | 2.745E-11 | TRUE | TRUE |
| SNAI1 | -0.871804529 | 0.000306041 | -0.70683344347037 | 0.606460816908256 | -1 | TRUE | FALSE | 1 | Hahn_only | | | | FALSE |
| SEC61A2 | 0.210464947 | 0.0000202301 | 0.145490977879922 | 0.606932805711609 | 1 | TRUE | FALSE | 1 | Hahn_only | -0.116 | 0.0484 | FALSE | TRUE |
| GATM | 0.856407501 | 0.0000497021 | 0.209896551549839 | 0.606932805711609 | 1 | TRUE | FALSE | 1 | Hahn_only | 0.916 | 0.000009737 | TRUE | TRUE |
| TSEN2 | -0.260100857 | 0.0000118198 | -0.0967654723531 | 0.607152212627025 | -1 | TRUE | FALSE | 1 | Hahn_only | -0.089 | 0.2537 | TRUE | FALSE |
| SLC1A5 | -1.164073132 | 2.49774E-19 | -0.285965381400196 | 0.60722619824835 | -1 | TRUE | FALSE | 1 | Hahn_only | -1.018 | 0.0000008993 | TRUE | TRUE |
| ST6GALNAC3 | -1.064238856 | 2.46049E-23 | -0.200366540897497 | 0.60722619824835 | -1 | TRUE | FALSE | 1 | Hahn_only | -0.308 | 0.1384 | TRUE | FALSE |
| FBLIM1 | -0.362168404 | 0.0000383153 | -0.10654497960727 | 0.60722619824835 | -1 | TRUE | FALSE | 1 | Hahn_only | -0.278 | 0.06427 | TRUE | FALSE |
| ELF4 | -0.507407543 | 0.0000963122 | -0.313713375744074 | 0.60722619824835 | -1 | TRUE | FALSE | 1 | Hahn_only | -0.171 | 0.2679 | TRUE | FALSE |
| CYB5B | 0.093776825 | 0.009931596 | 0.112141930970251 | 0.597497852089788 | 1 | TRUE | FALSE | 1 | Hahn_only | 0.066 | 0.2074 | TRUE | FALSE |
| AMZ2 | 0.150422404 | 0.000587044 | 0.0973751036446252 | 0.60722619824835 | 1 | TRUE | FALSE | 1 | Hahn_only | -0.061 | 0.6101 | FALSE | FALSE |

| gene | hahn_logFC | hahn_padj | meyer_logFC | meyer_FDR | direction | sig_hahn | sig_meyer | n_sig_bulk | sig_source | sc_logFC_pseudobulk | sc_adjP_pseudobulk | sc_same_direction | sc_sig_adjP_lt0.05 |
|---|---|---|---|---|---|---|---|---|---|---|---|---|---|
| PDGFRA | -0.756464555 | 0.000000779287 | -0.153886477195477 | 0.608203851085587 | -1 | TRUE | FALSE | 1 | Hahn_only | -0.476 | 0.02815 | TRUE | TRUE |
| PPP1R3C | 0.567388514 | 0.00000199094 | 0.172673302560778 | 0.608203851085587 | 1 | TRUE | FALSE | 1 | Hahn_only | 0.756 | 0.004187 | TRUE | TRUE |
| ZMYND12 | 1.306840409 | 1.02681E-20 | 0.499475970890428 | 0.610334598646424 | 1 | TRUE | FALSE | 1 | Hahn_only | 0.706 | 0.00005177 | TRUE | TRUE |
| TMEM201 | -0.330515349 | 0.00000000604524 | -0.139363039994081 | 0.610334598646424 | -1 | TRUE | FALSE | 1 | Hahn_only | -0.055 | 0.7294 | TRUE | FALSE |
| SZT2 | -0.245471863 | 0.00000375713 | -0.0679181999028901 | 0.610624873094674 | -1 | TRUE | FALSE | 1 | Hahn_only | -0.165 | 0.0006622 | TRUE | TRUE |
| VPS52 | 0.224581926 | 4.32584E-12 | 0.0707879678037327 | 0.610732765073348 | 1 | TRUE | FALSE | 1 | Hahn_only | 0.055 | 0.4442 | TRUE | FALSE |
| CERS2 | -0.419150045 | 3.95192E-19 | -0.0992328434022543 | 0.612895835181456 | -1 | TRUE | FALSE | 1 | Hahn_only | -0.302 | 0.00001642 | TRUE | TRUE |
| ECHDC3 | -0.696998152 | 3.09822E-11 | -0.21142476275284 | 0.612895835181456 | -1 | TRUE | FALSE | 1 | Hahn_only | -0.948 | 0.00003891 | TRUE | TRUE |
| MIER2 | -0.412389668 | 0.000000158333 | -0.159548695742163 | 0.612895835181456 | -1 | TRUE | FALSE | 1 | Hahn_only | -0.203 | 0.01629 | TRUE | TRUE |
| EBF1 | -0.483198341 | 0.00000411925 | -0.143971856192841 | 0.612895835181456 | -1 | TRUE | FALSE | 1 | Hahn_only | -0.212 | 0.2898 | TRUE | FALSE |
| PITPNC1 | -0.522829143 | 0.0000167864 | -0.143575316032612 | 0.612895835181456 | -1 | TRUE | FALSE | 1 | Hahn_only | -0.236 | 0.1498 | TRUE | FALSE |
| ISG15 | 0.778532416 | 0.0000000321538 | 0.385066613258241 | 0.613911094679263 | 1 | TRUE | FALSE | 1 | Hahn_only | -1.343 | 0.0001657 | FALSE | TRUE |
| UBE2L6 | 0.625776722 | 0.000000017547 | 0.212093050300644 | 0.614065255493505 | 1 | TRUE | FALSE | 1 | Hahn_only | 0.664 | 0.003919 | TRUE | TRUE |
| GPR22 | 0.39677236 | 0.016848262 | 0.157078166068864 | 0.597497852089788 | 1 | TRUE | FALSE | 1 | Hahn_only | 0.411 | 0.01181 | TRUE | TRUE |
| TPO | -1.039827337 | 0.00000000240144 | -0.274075185359793 | 0.614409295813364 | -1 | TRUE | FALSE | 1 | Hahn_only | -1.03 | 0.0001761 | TRUE | TRUE |
| AC007066.2 | 0.705798098 | 0.0000000834836 | 0.236236358478685 | 0.614409295813364 | 1 | TRUE | FALSE | 1 | Hahn_only | 0.149 | 0.3217 | TRUE | FALSE |
| PSMB4 | 0.103128525 | 0.031904045 | 0.109437146638777 | 0.582940189351297 | 1 | TRUE | FALSE | 1 | Hahn_only | | | | FALSE |
| NINJ2 | -0.483244997 | 0.002644027 | -0.369643651419007 | 0.612895835181456 | -1 | TRUE | FALSE | 1 | Hahn_only | -0.349 | 0.03902 | TRUE | TRUE |
| KCNIP2 | -0.828007112 | 0.001411674 | -0.317538944873438 | 0.614409295813364 | -1 | TRUE | FALSE | 1 | Hahn_only | -0.278 | 0.275 | TRUE | FALSE |
| HIC2 | -0.178393785 | 0.045908741 | -0.233705646693351 | 0.569955267178018 | -1 | TRUE | FALSE | 1 | Hahn_only | -0.008 | 0.9623 | TRUE | FALSE |
| SNRPB2 | 0.111450081 | 0.014137346 | 0.110784455789103 | 0.602219035110034 | 1 | TRUE | FALSE | 1 | Hahn_only | -0.094 | 0.385 | FALSE | FALSE |
| UAP1 | -0.534223891 | 4.97037E-13 | -0.184461306892171 | 0.616551621547628 | -1 | TRUE | FALSE | 1 | Hahn_only | -1.378 | 0.00000002897 | TRUE | TRUE |
| ADAM8 | 1.583148029 | 1.92193E-17 | 0.364670418684444 | 0.618627709276254 | 1 | TRUE | FALSE | 1 | Hahn_only | 0.657 | 0.003975 | TRUE | TRUE |
| EML4 | 0.374059331 | 0.0000586618 | 0.16832135672428 | 0.618961826677112 | 1 | TRUE | FALSE | 1 | Hahn_only | 0.345 | 0.0008376 | TRUE | TRUE |
| JDP2 | -0.226073012 | 0.001785566 | -0.130422967970999 | 0.617270462361893 | -1 | TRUE | FALSE | 1 | Hahn_only | -0.224 | 0.01345 | TRUE | TRUE |
| ZNF334 | 0.693322316 | 0.0000770626 | 0.265492108292406 | 0.619190466605529 | 1 | TRUE | FALSE | 1 | Hahn_only | 0.358 | 0.08096 | TRUE | FALSE |
| CEP41 | 0.265228625 | 0.000350645 | 0.198920490879097 | 0.619190466605529 | 1 | TRUE | FALSE | 1 | Hahn_only | 0.527 | 0.0002072 | TRUE | TRUE |
| EDF1 | 0.105954785 | 0.037968134 | 0.107007764938899 | 0.581614373428466 | 1 | TRUE | FALSE | 1 | Hahn_only | -0.873 | 0.004723 | FALSE | TRUE |
| TRIM68 | 0.218116526 | 0.000000764164 | 0.166362663035121 | 0.619663943069775 | 1 | TRUE | FALSE | 1 | Hahn_only | 1.134 | 0.0001121 | TRUE | TRUE |
| EPAS1 | -0.631901843 | 1.16108E-24 | -0.130610562837175 | 0.62023824480557 | -1 | TRUE | FALSE | 1 | Hahn_only | -0.367 | 0.01631 | TRUE | TRUE |
| DVL1 | -0.365377175 | 0.00000000475113 | -0.097863077287773 | 0.62023824480557 | -1 | TRUE | FALSE | 1 | Hahn_only | -0.236 | 0.02293 | TRUE | TRUE |
| BLCAP | 0.109314293 | 0.003755064 | 0.0764901114513391 | 0.617270462361893 | 1 | TRUE | FALSE | 1 | Hahn_only | -0.136 | 0.1619 | FALSE | FALSE |
| GPR4 | -1.740287997 | 1.755E-40 | -0.210958845973442 | 0.621244285519453 | -1 | TRUE | FALSE | 1 | Hahn_only | | | | FALSE |
| HMGN2 | 0.850644214 | 1.13748E-30 | 0.103485551060666 | 0.621841000741169 | 1 | TRUE | FALSE | 1 | Hahn_only | 0.953 | 0.0000007179 | TRUE | TRUE |
| OCIAD1 | 0.116187497 | 0.009225637 | 0.0732061818922434 | 0.612895835181456 | 1 | TRUE | FALSE | 1 | Hahn_only | 0.06 | 0.178 | TRUE | FALSE |
| QPCT | 0.477205918 | 0.009827524 | 0.581586822751384 | 0.61293330426275 | 1 | TRUE | FALSE | 1 | Hahn_only | | | | FALSE |
| ACAP1 | 1.039860004 | 0.0000014848 | 0.439045288299753 | 0.623262352958256 | 1 | TRUE | FALSE | 1 | Hahn_only | 0.099 | 0.323 | TRUE | FALSE |
| IFI44 | 0.986039128 | 1.4803E-12 | 0.267946305336062 | 0.623597136629731 | 1 | TRUE | FALSE | 1 | Hahn_only | 0.976 | 0.00001539 | TRUE | TRUE |
| GABARAPL2 | 0.256451468 | 0.000000763679 | 0.0816916182398043 | 0.623834293234454 | 1 | TRUE | FALSE | 1 | Hahn_only | -0.201 | 0.5233 | FALSE | FALSE |
| NAGPA | 0.470690881 | 1.14121E-11 | 0.155625742965749 | 0.624397852646599 | 1 | TRUE | FALSE | 1 | Hahn_only | 0.045 | 0.7069 | TRUE | FALSE |
| MPDU1 | -0.445933931 | 1.74428E-11 | -0.158277870887126 | 0.624399440125769 | -1 | TRUE | FALSE | 1 | Hahn_only | -0.329 | 0.0003435 | TRUE | TRUE |
| RBM19 | -0.308901902 | 0.00000000169803 | -0.0738071712641274 | 0.62465732804205 | -1 | TRUE | FALSE | 1 | Hahn_only | -0.083 | 0.1252 | TRUE | FALSE |
| MKNK2 | -0.550704435 | 3.48703E-11 | -0.121390666326362 | 0.626044552994727 | -1 | TRUE | FALSE | 1 | Hahn_only | -0.56 | 0.007021 | TRUE | TRUE |
| NECAB3 | 0.347964843 | 0.0000000164132 | 0.118531657063316 | 0.626044552994727 | 1 | TRUE | FALSE | 1 | Hahn_only | -0.068 | 0.7186 | FALSE | FALSE |
| MRPL46 | 0.514741642 | 0.0000000242624 | 0.133052509138011 | 0.626044552994727 | 1 | TRUE | FALSE | 1 | Hahn_only | 0.205 | 0.3892 | TRUE | FALSE |
| LYPLAL1 | 0.339354751 | 0.00000737843 | 0.109482156241877 | 0.626044552994727 | 1 | TRUE | FALSE | 1 | Hahn_only | 0.367 | 0.0001438 | TRUE | TRUE |
| UBXN1 | -0.118936051 | 0.01093599 | -0.0831560058382232 | 0.615120517507487 | -1 | TRUE | FALSE | 1 | Hahn_only | -0.921 | 0.00001243 | TRUE | TRUE |
| ARHGAP23 | -0.298201929 | 0.000106267 | -0.0942965462325274 | 0.626044552994727 | -1 | TRUE | FALSE | 1 | Hahn_only | -0.037 | 0.7588 | TRUE | FALSE |
| DEXI | -0.145904604 | 0.02815258 | -0.121390852484251 | 0.59843174156406 | -1 | TRUE | FALSE | 1 | Hahn_only | 0.384 | 0.003192 | FALSE | TRUE |
| UBAP2 | -0.16618911 | 0.004322264 | -0.0938072272336194 | 0.623434327131916 | -1 | TRUE | FALSE | 1 | Hahn_only | -0.048 | 0.5449 | TRUE | FALSE |
| TRIM47 | -0.299389411 | 0.004860707 | -0.211677583284973 | 0.623286194618942 | -1 | TRUE | FALSE | 1 | Hahn_only | -0.353 | 0.1331 | TRUE | FALSE |
| ACADM | 0.160489613 | 0.034605097 | 0.119195406728763 | 0.593898514683832 | 1 | TRUE | FALSE | 1 | Hahn_only | 0.15 | 0.1169 | TRUE | FALSE |
| INPP5D | 0.545422344 | 0.0000135927 | 0.192748630405122 | 0.629025595809798 | 1 | TRUE | FALSE | 1 | Hahn_only | 0.576 | 0.001967 | TRUE | TRUE |
| MYBL1 | 0.671388807 | 0.0000141233 | 0.235338510832833 | 0.629692143878832 | 1 | TRUE | FALSE | 1 | Hahn_only | 0.846 | 0.00008387 | TRUE | TRUE |
| RPS7P11 | -0.177963846 | 0.003807937 | -0.565555395029359 | 0.626044552994727 | -1 | TRUE | FALSE | 1 | Hahn_only | | | | FALSE |
| NPM1 | -0.139115898 | 0.027389106 | -0.101279876395647 | 0.602535712885852 | -1 | TRUE | FALSE | 1 | Hahn_only | -0.27 | 0.001248 | TRUE | TRUE |

| gene | hahn_logFC | hahn_padj | meyer_logFC | meyer_FDR | direction | sig_hahn | sig_meyer | n_sig_bulk | sig_source | sc_logFC_pseudobulk | sc_adjP_pseudobulk | sc_same_direction | sc_sig_adjP_lt0.05 |
|---|---|---|---|---|---|---|---|---|---|---|---|---|---|
| DPH5 | 0.151238007 | 0.005254042 | 0.122595979557124 | 0.624999812087001 | 1 | TRUE | FALSE | 1 | Hahn_only | 0.175 | 0.005802 | TRUE | TRUE |
| FNTB | 0.211125283 | 0.005868955 | 0.156442510157482 | 0.62465732804205 | 1 | TRUE | FALSE | 1 | Hahn_only | 0.045 | 0.5041 | TRUE | FALSE |
| VGLL3 | -1.536415429 | 1.24328E-17 | -0.304042979553185 | 0.631227238461365 | -1 | TRUE | FALSE | 1 | Hahn_only | -0.964 | 0.0001148 | TRUE | TRUE |
| ANKEF1 | -0.385039176 | 0.007167419 | -0.331626549098369 | 0.62465732804205 | -1 | TRUE | FALSE | 1 | Hahn_only | -0.027 | 0.9273 | TRUE | FALSE |
| PRMT2 | 0.551793622 | 8.74642E-27 | 0.0848853581488318 | 0.631915744084899 | 1 | TRUE | FALSE | 1 | Hahn_only | 0.461 | 0.0000002164 | TRUE | TRUE |
| TPMT | -0.220229432 | 0.000150513 | -0.127159172462712 | 0.631915744084899 | -1 | TRUE | FALSE | 1 | Hahn_only | -0.059 | 0.5824 | TRUE | FALSE |
| PIP5K1A | 0.137136855 | 0.001086026 | 0.0817384899320296 | 0.631194781520002 | 1 | TRUE | FALSE | 1 | Hahn_only | -0.085 | 0.1467 | FALSE | FALSE |
| MINDY2 | -0.186160249 | 0.044536883 | -0.0974675485797527 | 0.588296942111858 | -1 | TRUE | FALSE | 1 | Hahn_only | 0.176 | 0.021 | FALSE | TRUE |
| CACNA1H | -0.768797005 | 2.56867E-10 | -0.211128780744178 | 0.633225823523568 | -1 | TRUE | FALSE | 1 | Hahn_only | -0.851 | 0.000008967 | TRUE | TRUE |
| MYEF2 | 0.216850645 | 0.014223207 | 0.136714477288691 | 0.619102439296384 | 1 | TRUE | FALSE | 1 | Hahn_only | 0.169 | 0.2647 | TRUE | FALSE |
| STX8 | -0.133932032 | 0.020775577 | -0.133765715738314 | 0.612895835181456 | -1 | TRUE | FALSE | 1 | Hahn_only | 0.028 | 0.5995 | FALSE | FALSE |
| RGMA | -0.750511342 | 1.96008E-10 | -0.15595059843881 | 0.634208688881279 | -1 | TRUE | FALSE | 1 | Hahn_only | -0.05 | 0.7927 | TRUE | FALSE |
| WNK3 | -1.898748066 | 2.03309E-29 | -0.370877479639713 | 0.635176405678958 | -1 | TRUE | FALSE | 1 | Hahn_only | -1.249 | 0.00000008411 | TRUE | TRUE |
| TFCP2 | 0.180025806 | 0.00000000252882 | 0.0838847062594664 | 0.635176405678958 | 1 | TRUE | FALSE | 1 | Hahn_only | 0.223 | 0.00002499 | TRUE | TRUE |
| CRADD | 0.339274951 | 0.0000000324801 | 0.109206017531814 | 0.635176405678958 | 1 | TRUE | FALSE | 1 | Hahn_only | -0.037 | 0.7335 | FALSE | FALSE |
| ATAT1 | 0.522001379 | 0.00000101718 | 0.183313887932066 | 0.635176405678958 | 1 | TRUE | FALSE | 1 | Hahn_only | 0.011 | 0.9173 | TRUE | FALSE |
| GFPT2 | -1.285401979 | 3.7159E-18 | -0.49538025963591 | 0.635533463293936 | -1 | TRUE | FALSE | 1 | Hahn_only | -1.208 | 0.00001396 | TRUE | TRUE |
| VIPAS39 | 0.301128529 | 0.00000000812106 | 0.126440293200372 | 0.63554473689503 | 1 | TRUE | FALSE | 1 | Hahn_only | 0.252 | 0.0005216 | TRUE | TRUE |
| AC135050.6 | -0.221464641 | 0.000182159 | -0.224519248121233 | 0.635533463293936 | -1 | TRUE | FALSE | 1 | Hahn_only | | | | FALSE |
| FOXP4 | -0.474593995 | 5.42226E-12 | -0.127425719015281 | 0.635974065469573 | -1 | TRUE | FALSE | 1 | Hahn_only | -0.114 | 0.321 | TRUE | FALSE |
| SYN2 | -2.004042062 | 0.0000000116186 | -0.632306339796901 | 0.636430001633957 | -1 | TRUE | FALSE | 1 | Hahn_only | -1.661 | 0.0000000311 | TRUE | TRUE |
| LOH12CR2 | 0.653856514 | 3.60957E-11 | 0.323653038719999 | 0.636708654082051 | 1 | TRUE | FALSE | 1 | Hahn_only | | | | FALSE |
| CHST10 | 0.193777785 | 0.000806322 | 0.161604094954978 | 0.635963298776503 | 1 | TRUE | FALSE | 1 | Hahn_only | 0.38 | 0.001984 | TRUE | TRUE |
| TBL3 | -0.139500796 | 0.017679576 | -0.126615960796537 | 0.619663943069775 | -1 | TRUE | FALSE | 1 | Hahn_only | -0.241 | 0.1631 | TRUE | FALSE |
| CEP250 | -0.213709209 | 0.0000657546 | -0.0763590042342684 | 0.637729077207956 | -1 | TRUE | FALSE | 1 | Hahn_only | 0.187 | 0.006881 | FALSE | TRUE |
| RHOBTB1 | 0.230020948 | 0.024574626 | 0.118853369406729 | 0.613735786549146 | 1 | TRUE | FALSE | 1 | Hahn_only | 0.328 | 0.007016 | TRUE | TRUE |
| LINC00526 | 0.419355971 | 0.0000255251 | 0.538952343691935 | 0.638383845687271 | 1 | TRUE | FALSE | 1 | Hahn_only | | | | FALSE |
| LSM7 | 0.309520873 | 0.00000447341 | 0.195937118990848 | 0.638813967964722 | 1 | TRUE | FALSE | 1 | Hahn_only | 0.042 | 0.8257 | TRUE | FALSE |
| REV1 | -0.741701621 | 6.47432E-14 | -0.0824566271203518 | 0.639000811338722 | -1 | TRUE | FALSE | 1 | Hahn_only | -0.004 | 0.9564 | TRUE | FALSE |
| PPP2R5A | -0.380661145 | 2.71738E-11 | -0.0740059204999836 | 0.639117716398796 | -1 | TRUE | FALSE | 1 | Hahn_only | -0.292 | 0.003519 | TRUE | TRUE |
| ATP11C | -0.337057653 | 0.0000320449 | -0.134060091725939 | 0.639211544767223 | -1 | TRUE | FALSE | 1 | Hahn_only | 0.115 | 0.2624 | FALSE | FALSE |
| FAHD2CP | 0.346987488 | 0.000141329 | 0.230135895686025 | 0.639257960425733 | 1 | TRUE | FALSE | 1 | Hahn_only | | | | FALSE |
| RPL5 | -0.101258301 | 0.046272291 | -0.0887519715122958 | 0.593228832917497 | -1 | TRUE | FALSE | 1 | Hahn_only | | | | FALSE |
| PDE1B | -0.437067018 | 0.000189014 | -0.205588826485611 | 0.639391827978384 | -1 | TRUE | FALSE | 1 | Hahn_only | -0.351 | 0.1281 | TRUE | FALSE |
| TRABD2B | -0.41629589 | 0.008599006 | -0.303328942391774 | 0.630994591989485 | -1 | TRUE | FALSE | 1 | Hahn_only | -0.54 | 0.02684 | TRUE | TRUE |
| AL031123.2 | 0.938889481 | 6.22098E-19 | 0.331814524365692 | 0.639791457692057 | 1 | TRUE | FALSE | 1 | Hahn_only | | | | FALSE |
| POLA1 | -0.283597689 | 0.000000168725 | -0.0929708330481948 | 0.63998134173768 | -1 | TRUE | FALSE | 1 | Hahn_only | 0.083 | 0.1137 | FALSE | FALSE |
| BMP2 | -0.712424029 | 0.000000239919 | -0.383587702006174 | 0.63998134173768 | -1 | TRUE | FALSE | 1 | Hahn_only | -0.825 | 0.001747 | TRUE | TRUE |
| C1D | 0.154921664 | 0.024128241 | 0.134138797782871 | 0.615879975044168 | 1 | TRUE | FALSE | 1 | Hahn_only | 0.112 | 0.05504 | TRUE | FALSE |
| ITGA4 | 0.658076809 | 0.001718859 | 0.293515760484641 | 0.638631901278962 | 1 | TRUE | FALSE | 1 | Hahn_only | 1.006 | 0.0002789 | TRUE | TRUE |
| ACSS1 | -0.369892733 | 0.001460657 | -0.134333365124484 | 0.639117716398796 | -1 | TRUE | FALSE | 1 | Hahn_only | -0.278 | 0.09461 | TRUE | FALSE |
| MTA2 | -0.33234392 | 4.99999E-16 | -0.0882348612684082 | 0.640655026983368 | -1 | TRUE | FALSE | 1 | Hahn_only | -0.42 | 0.01195 | TRUE | TRUE |
| ZNF697 | 0.194136476 | 0.0120042 | 0.15649498369723 | 0.629025595809798 | 1 | TRUE | FALSE | 1 | Hahn_only | 0.26 | 0.02022 | TRUE | TRUE |
| CCNYL1 | -0.290028998 | 0.00000002714 | -0.19530153034208 | 0.641331993166306 | -1 | TRUE | FALSE | 1 | Hahn_only | -0.075 | 0.3342 | TRUE | FALSE |
| RFX5 | 0.203122893 | 0.003226982 | 0.116252543002668 | 0.638257788064044 | 1 | TRUE | FALSE | 1 | Hahn_only | 0.19 | 0.4804 | TRUE | FALSE |
| MRPS5 | -0.121882511 | 0.013641789 | -0.079264715600841 | 0.628148434407595 | -1 | TRUE | FALSE | 1 | Hahn_only | -0.117 | 0.1087 | TRUE | FALSE |
| SLC25A43 | -0.294401365 | 0.007742263 | -0.29377672930362 | 0.634208688881279 | -1 | TRUE | FALSE | 1 | Hahn_only | 0.255 | 0.02921 | FALSE | TRUE |
| SMIM30 | 0.334714172 | 0.00000024382 | 0.112404959920734 | 0.641961243778656 | 1 | TRUE | FALSE | 1 | Hahn_only | 0.874 | 0.03244 | TRUE | TRUE |
| CRTC2 | -0.236284268 | 0.000221227 | -0.109663047433264 | 0.641917320973056 | -1 | TRUE | FALSE | 1 | Hahn_only | -0.243 | 0.0009512 | TRUE | TRUE |
| NEO1 | -0.229463044 | 0.000447846 | -0.147138747213907 | 0.641917320973056 | -1 | TRUE | FALSE | 1 | Hahn_only | 0.052 | 0.5203 | FALSE | FALSE |
| PPP3CA | -0.343004961 | 1.53403E-10 | -0.0885223904387 | 0.642583813912028 | -1 | TRUE | FALSE | 1 | Hahn_only | 0.112 | 0.3704 | FALSE | FALSE |
| AC008124.1 | 0.316493316 | 0.0000000196616 | 0.0998882561478962 | 0.642583813912028 | 1 | TRUE | FALSE | 1 | Hahn_only | 0.265 | 0.02297 | TRUE | TRUE |
| DEPTOR | -0.448867081 | 0.0000692664 | -0.127773128391203 | 0.642583813912028 | -1 | TRUE | FALSE | 1 | Hahn_only | 0.206 | 0.07903 | FALSE | FALSE |
| ANKRD27 | -0.294662671 | 0.00000136495 | -0.0903710924707126 | 0.6427517710114 | -1 | TRUE | FALSE | 1 | Hahn_only | -0.215 | 0.003649 | TRUE | TRUE |
| GARNL3 | 0.755759352 | 1.19304E-11 | 0.108316152867048 | 0.643080276291785 | 1 | TRUE | FALSE | 1 | Hahn_only | 0.555 | 0.0007941 | TRUE | TRUE |
| EHMT1 | -0.113370374 | 0.004697241 | -0.0592073344326522 | 0.638631901278962 | -1 | TRUE | FALSE | 1 | Hahn_only | -0.149 | 0.0002165 | TRUE | TRUE |

| gene | hahn_logFC | hahn_padj | meyer_logFC | meyer_FDR | direction | sig_hahn | sig_meyer | n_sig_bulk | sig_source | sc_logFC_pseudobulk | sc_adjP_pseudobulk | sc_same_direction | sc_sig_adjP_lt0.05 |
|---|---|---|---|---|---|---|---|---|---|---|---|---|---|
| MT-ND1 | -0.250761472 | 0.003807016 | -0.222060385323705 | 0.63998134173768 | -1 | TRUE | FALSE | 1 | Hahn_only | | | | FALSE |
| XPO4 | 0.848711623 | 1.63085E-19 | 0.127818317337311 | 0.644547962317828 | 1 | TRUE | FALSE | 1 | Hahn_only | 0.328 | 0.00008818 | TRUE | TRUE |
| RNF170 | 0.272180453 | 0.0000000110242 | 0.105806420024808 | 0.644584273717058 | 1 | TRUE | FALSE | 1 | Hahn_only | 0.259 | 0.0004842 | TRUE | TRUE |
| ATRAID | 0.191540691 | 0.000193012 | 0.0724406943061683 | 0.644547962317828 | 1 | TRUE | FALSE | 1 | Hahn_only | 0.808 | 0.01192 | TRUE | TRUE |
| ANKRD54 | 0.195643807 | 0.000301804 | 0.134828195753183 | 0.644584273717058 | 1 | TRUE | FALSE | 1 | Hahn_only | 0.013 | 0.879 | TRUE | FALSE |
| PGM2L1 | -0.365806102 | 0.00069058 | -0.207499874858271 | 0.644584273717058 | -1 | TRUE | FALSE | 1 | Hahn_only | 0.339 | 0.063 | FALSE | FALSE |
| PKIA | 0.15804854 | 0.038337496 | 0.0892589451551177 | 0.607108862068378 | 1 | TRUE | FALSE | 1 | Hahn_only | 0.381 | 0.04312 | TRUE | TRUE |
| SLC2A11 | 0.404157759 | 0.000999769 | 0.114873864185745 | 0.644547962317828 | 1 | TRUE | FALSE | 1 | Hahn_only | -0.09 | 0.6343 | FALSE | FALSE |
| SERPINB8 | -1.658372125 | 2.0818E-44 | -0.519624181670472 | 0.645556793217655 | -1 | TRUE | FALSE | 1 | Hahn_only | -1.011 | 0.000003041 | TRUE | TRUE |
| ARHGAP32 | -0.325634752 | 0.000087595 | -0.142700872910505 | 0.645570590888464 | -1 | TRUE | FALSE | 1 | Hahn_only | -0.418 | 0.00004048 | TRUE | TRUE |
| DYRK1B | 0.328441484 | 0.003787125 | 0.197632881917517 | 0.642758286387443 | 1 | TRUE | FALSE | 1 | Hahn_only | 0.104 | 0.4087 | TRUE | FALSE |
| RCN2 | 0.031670143 | 0.587125747 | 0.196547072643317 | 0.0598513591037525 | 1 | FALSE | TRUE | 1 | Meyer_only | 0.172 | 0.1542 | TRUE | FALSE |
| NLRC5 | 0.776347398 | 0.00000000233126 | 0.103133263226112 | 0.647734778945472 | 1 | TRUE | FALSE | 1 | Hahn_only | 0.939 | 0.000006825 | TRUE | TRUE |
| SUMO1 | 0.150068446 | 0.001257268 | 0.0849298546481375 | 0.647539880766296 | 1 | TRUE | FALSE | 1 | Hahn_only | 0.032 | 0.5334 | TRUE | FALSE |
| POGK | -0.360600811 | 8.34168E-20 | -0.0901711800945243 | 0.649445286737399 | -1 | TRUE | FALSE | 1 | Hahn_only | -0.347 | 0.0000009465 | TRUE | TRUE |
| ZNF546 | 0.616630313 | 5.9679E-19 | 0.124793449639935 | 0.64983109107059 | 1 | TRUE | FALSE | 1 | Hahn_only | 0.251 | 0.0004794 | TRUE | TRUE |
| LIMK2 | 0.223959124 | 0.005303172 | 0.116896555825316 | 0.644584273717058 | 1 | TRUE | FALSE | 1 | Hahn_only | 0.281 | 0.002346 | TRUE | TRUE |
| METTL21EP | 1.206922073 | 0.00000000198883 | 0.305399338291217 | 0.650151430330262 | 1 | TRUE | FALSE | 1 | Hahn_only | | | | FALSE |
| CRAT | 0.143436366 | 0.01072448 | 0.127881005063241 | 0.639585612743991 | 1 | TRUE | FALSE | 1 | Hahn_only | -0.296 | 0.01275 | FALSE | TRUE |
| EMP1 | -1.326503184 | 9.76061E-23 | -0.183862714159662 | 0.651368530190199 | -1 | TRUE | FALSE | 1 | Hahn_only | -1.129 | 0.0000009352 | TRUE | TRUE |
| EMP2 | -0.173691848 | 0.043728363 | -0.132204288320175 | 0.607893452709591 | -1 | TRUE | FALSE | 1 | Hahn_only | -0.057 | 0.3435 | TRUE | FALSE |
| DIO2 | 0.52902858 | 0.013140155 | 0.461181251770866 | 0.639257960425733 | 1 | TRUE | FALSE | 1 | Hahn_only | 0.738 | 0.002242 | TRUE | TRUE |
| RAD52 | 0.469062389 | 0.0000000344684 | 0.150793189442812 | 0.65424804044806 | 1 | TRUE | FALSE | 1 | Hahn_only | 0.054 | 0.3808 | TRUE | FALSE |
| MMRN2 | -0.349515212 | 0.0000218972 | -0.0944989295990876 | 0.65424804044806 | -1 | TRUE | FALSE | 1 | Hahn_only | 0.043 | 0.8243 | FALSE | FALSE |
| VIPR2 | -0.248973441 | 0.009920122 | -0.132224631494326 | 0.644584273717058 | -1 | TRUE | FALSE | 1 | Hahn_only | -0.141 | 0.4218 | TRUE | FALSE |
| IGF2R | -0.587989432 | 9.59197E-17 | -0.0727482129187822 | 0.654512885434278 | -1 | TRUE | FALSE | 1 | Hahn_only | -0.084 | 0.1415 | TRUE | FALSE |
| TMEM63B | -0.226770767 | 0.0000195773 | -0.106850091910216 | 0.655011539990664 | -1 | TRUE | FALSE | 1 | Hahn_only | -0.229 | 0.003568 | TRUE | TRUE |
| RPL3P4 | -0.335950836 | 0.001675475 | -0.501954682065955 | 0.653651030101081 | -1 | TRUE | FALSE | 1 | Hahn_only | | | | FALSE |
| ZNF219 | -0.249525862 | 0.000525647 | -0.0945221662669319 | 0.655047904229743 | -1 | TRUE | FALSE | 1 | Hahn_only | -0.233 | 0.03972 | TRUE | TRUE |
| HOMER2 | 0.281647183 | 0.0000118198 | 0.100942132128277 | 0.655829636043796 | 1 | TRUE | FALSE | 1 | Hahn_only | 0.467 | 0.0007931 | TRUE | TRUE |
| TMEM9 | 0.170090594 | 0.003333052 | 0.15405866226251 | 0.652772818809456 | 1 | TRUE | FALSE | 1 | Hahn_only | 0.03 | 0.857 | TRUE | FALSE |
| AREG | -3.51327773 | 3.08149E-21 | -0.8457671104536 | 0.65618116529114 | -1 | TRUE | FALSE | 1 | Hahn_only | -2.931 | 0.000004226 | TRUE | TRUE |
| ERF | -0.144643127 | 0.045520942 | -0.162038769576368 | 0.610732765073348 | -1 | TRUE | FALSE | 1 | Hahn_only | -0.282 | 0.06327 | TRUE | FALSE |
| AL139287.1 | 0.390283586 | 0.036254087 | 0.39397670199806 | 0.620138620858165 | 1 | TRUE | FALSE | 1 | Hahn_only | | | | FALSE |
| PTPA | 0.202968129 | 0.0000233727 | 0.105342631302965 | 0.656679485093912 | 1 | TRUE | FALSE | 1 | Hahn_only | 0.238 | 0.0007593 | TRUE | TRUE |
| ZNF25 | 0.119364272 | 0.014931701 | 0.0836015013622055 | 0.641917320973056 | 1 | TRUE | FALSE | 1 | Hahn_only | 0.171 | 0.00834 | TRUE | TRUE |
| DBN1 | -0.217192693 | 0.0311198 | -0.153413533907165 | 0.626044552994727 | -1 | TRUE | FALSE | 1 | Hahn_only | -0.363 | 0.02675 | TRUE | TRUE |
| RARA | -0.268496958 | 0.001653182 | -0.168865704783262 | 0.655829636043796 | -1 | TRUE | FALSE | 1 | Hahn_only | -0.149 | 0.2396 | TRUE | FALSE |
| COPS7B | 0.580068136 | 2.07898E-24 | 0.130389200903615 | 0.657605593405071 | 1 | TRUE | FALSE | 1 | Hahn_only | 0.227 | 0.004382 | TRUE | TRUE |
| ACYP1 | 0.571640883 | 4.06312E-12 | 0.179585881920809 | 0.657605593405071 | 1 | TRUE | FALSE | 1 | Hahn_only | 0.013 | 0.9026 | TRUE | FALSE |
| MARF1 | -0.254460522 | 0.00000333367 | -0.0797422069339308 | 0.657801500010715 | -1 | TRUE | FALSE | 1 | Hahn_only | 0.087 | 0.1511 | FALSE | FALSE |
| CDH19 | -1.084694982 | 0.00000000334662 | -0.190114578782892 | 0.658201725524518 | -1 | TRUE | FALSE | 1 | Hahn_only | -1.08 | 0.0000321 | TRUE | TRUE |
| SF3B6 | 0.226338731 | 0.000011618 | 0.0786846104877097 | 0.658201725524518 | 1 | TRUE | FALSE | 1 | Hahn_only | -0.623 | 0.006399 | FALSE | TRUE |
| SNX16 | -0.147166493 | 0.012831206 | -0.143264482851661 | 0.646170329545323 | -1 | TRUE | FALSE | 1 | Hahn_only | -0.071 | 0.4111 | TRUE | FALSE |
| KLF15 | -1.141652787 | 4.10279E-14 | -0.188223297374507 | 0.659202691590065 | -1 | TRUE | FALSE | 1 | Hahn_only | -1.565 | 0.00000000194 | TRUE | TRUE |
| RPLP0 | -0.439523464 | 2.85331E-10 | -0.10828965187112 | 0.659202691590065 | -1 | TRUE | FALSE | 1 | Hahn_only | | | | FALSE |
| APOD | -1.53266853 | 1.48749E-13 | -0.257152481702503 | 0.659685739106424 | -1 | TRUE | FALSE | 1 | Hahn_only | -2.098 | 0.000000006614 | TRUE | TRUE |
| MRPS25 | -0.451305052 | 0.0000000501742 | -0.13305762339384 | 0.65970289210721 | -1 | TRUE | FALSE | 1 | Hahn_only | -0.892 | 0.0000002739 | TRUE | TRUE |
| PRKAR2B | 0.504408657 | 0.000000849672 | 0.13927902417663 | 0.65970289210721 | 1 | TRUE | FALSE | 1 | Hahn_only | 0.416 | 0.2807 | TRUE | FALSE |
| PRKAB1 | -0.124324833 | 0.003822294 | -0.130642667014029 | 0.658201725524518 | -1 | TRUE | FALSE | 1 | Hahn_only | -0.236 | 0.003976 | TRUE | TRUE |
| FYB1 | 0.632571883 | 0.0062194 | 0.263082368944853 | 0.656271109175638 | 1 | TRUE | FALSE | 1 | Hahn_only | 0.388 | 0.1011 | TRUE | FALSE |
| SERPINA5 | -0.8260662 | 0.001828475 | -0.4741144233093 | 0.660868232683288 | -1 | TRUE | FALSE | 1 | Hahn_only | | | | FALSE |
| NUDT4 | -0.347891338 | 0.001608986 | -0.131483765708213 | 0.661777895152146 | -1 | TRUE | FALSE | 1 | Hahn_only | -0.626 | 0.0007277 | TRUE | TRUE |
| LRRC17 | 1.024482509 | 3.45825E-10 | 0.316583807057436 | 0.664129842163347 | 1 | TRUE | FALSE | 1 | Hahn_only | 0.883 | 0.0000004076 | TRUE | TRUE |
| CCDC141 | 0.218041938 | 0.006960592 | 0.0918587484676772 | 0.657801500010715 | 1 | TRUE | FALSE | 1 | Hahn_only | 0.167 | 0.4513 | TRUE | FALSE |
| SEC22B | -0.154043352 | 0.00000230082 | -0.0990927734136147 | 0.664761335489297 | -1 | TRUE | FALSE | 1 | Hahn_only | -0.183 | 0.01341 | TRUE | TRUE |

| gene | hahn_logFC | hahn_padj | meyer_logFC | meyer_FDR | direction | sig_hahn | sig_meyer | n_sig_bulk | sig_source | sc_logFC_pseudobulk | sc_adjP_pseudobulk | sc_same_direction | sc_sig_adjP_lt0.05 |
|---|---|---|---|---|---|---|---|---|---|---|---|---|---|
| SND1 | -0.344133085 | 1.49579E-11 | -0.0818711175255276 | 0.665174915078242 | -1 | TRUE | FALSE | 1 | Hahn_only | -0.301 | 0.00006969 | TRUE | TRUE |
| LINC01128 | -0.545384981 | 2.50359E-12 | -0.101188962255199 | 0.66533982958832 | -1 | TRUE | FALSE | 1 | Hahn_only | -0.686 | 0.0006251 | TRUE | TRUE |
| SCN3A | -1.139217447 | 2.78408E-12 | -0.259461405594896 | 0.666511384689016 | -1 | TRUE | FALSE | 1 | Hahn_only | -0.067 | 0.7908 | TRUE | FALSE |
| TGFBRAP1 | -0.432626258 | 7.10357E-31 | -0.0890933556033163 | 0.666726287443644 | -1 | TRUE | FALSE | 1 | Hahn_only | -0.013 | 0.87 | TRUE | FALSE |
| DACT3 | 0.499856577 | 0.000500982 | 0.312469649629416 | 0.666511384689016 | 1 | TRUE | FALSE | 1 | Hahn_only | 0.443 | 0.01786 | TRUE | TRUE |
| MGST1 | -2.391545013 | 1.33429E-25 | -0.570340440096854 | 0.667081425892378 | -1 | TRUE | FALSE | 1 | Hahn_only | -2.31 | 2.513E-11 | TRUE | TRUE |
| PEX1 | 0.117934658 | 0.023048918 | 0.0750998654271599 | 0.644120204770695 | 1 | TRUE | FALSE | 1 | Hahn_only | 0.058 | 0.3764 | TRUE | FALSE |
| MAGEF1 | 0.244145071 | 0.00000000442743 | 0.102827490822068 | 0.66743729388422 | 1 | TRUE | FALSE | 1 | Hahn_only | -0.422 | 0.5747 | FALSE | FALSE |
| PTBP3 | -0.374629607 | 0.00000364013 | -0.116921518116296 | 0.667500657669634 | -1 | TRUE | FALSE | 1 | Hahn_only | -0.085 | 0.5124 | TRUE | FALSE |
| ARMCX6 | 0.513611178 | 2.22077E-18 | 0.176273996840788 | 0.667859534096557 | 1 | TRUE | FALSE | 1 | Hahn_only | 0.274 | 0.1324 | TRUE | FALSE |
| NFKBIZ | -0.918798171 | 1.61935E-15 | -0.33402339036563 | 0.667996020818261 | -1 | TRUE | FALSE | 1 | Hahn_only | -0.883 | 0.000004173 | TRUE | TRUE |
| ACSL6 | 0.455241302 | 0.004779025 | 0.419894332402921 | 0.663353034262393 | 1 | TRUE | FALSE | 1 | Hahn_only | -0.116 | 0.629 | FALSE | FALSE |
| SYN1 | -0.300112365 | 0.00016475 | -0.168106894723296 | 0.667996020818261 | -1 | TRUE | FALSE | 1 | Hahn_only | -0.329 | 0.1878 | TRUE | FALSE |
| OAS3 | 1.159738227 | 2.65535E-13 | 0.256047861054893 | 0.668501468022192 | 1 | TRUE | FALSE | 1 | Hahn_only | 1.109 | 0.00001777 | TRUE | TRUE |
| SEMA5B | 0.980821683 | 9.40716E-10 | 0.230823880562816 | 0.668501468022192 | 1 | TRUE | FALSE | 1 | Hahn_only | 1.244 | 0.000004947 | TRUE | TRUE |
| RPLP0P6 | -0.461520607 | 0.00000000104544 | -0.307112893890837 | 0.66857787404995 | -1 | TRUE | FALSE | 1 | Hahn_only | | | | FALSE |
| LAPTM4A | -0.336032808 | 0.0000000183936 | -0.0968414815252787 | 0.66857787404995 | -1 | TRUE | FALSE | 1 | Hahn_only | -0.773 | 0.0001004 | TRUE | TRUE |
| PMEPA1 | 0.252468329 | 0.018892245 | 0.218923520409815 | 0.650077467446065 | 1 | TRUE | FALSE | 1 | Hahn_only | 0.206 | 0.2662 | TRUE | FALSE |
| LRRC77P | 1.691022791 | 2.84112E-30 | 0.206850976250963 | 0.669299344993001 | 1 | TRUE | FALSE | 1 | Hahn_only | | | | FALSE |
| RNF125 | -0.912473669 | 2.17493E-13 | -0.24661936954329 | 0.669299344993001 | -1 | TRUE | FALSE | 1 | Hahn_only | 0.223 | 0.242 | FALSE | FALSE |
| TMEM170A | 0.229583906 | 0.00000630252 | 0.121510030765145 | 0.669299344993001 | 1 | TRUE | FALSE | 1 | Hahn_only | 0.515 | 0.000001692 | TRUE | TRUE |
| PFKL | 0.103636683 | 0.03175918 | 0.0985783795239676 | 0.638383845687271 | 1 | TRUE | FALSE | 1 | Hahn_only | -0.104 | 0.3932 | FALSE | FALSE |
| LCN10 | -3.06617423 | 2.13282E-24 | -0.739085870235997 | 0.67036088651691 | -1 | TRUE | FALSE | 1 | Hahn_only | -2.252 | 0.0000009237 | TRUE | TRUE |
| NOS1 | 2.106162874 | 0.0000000406765 | 0.785918039919819 | 0.67036088651691 | 1 | TRUE | FALSE | 1 | Hahn_only | 1.14 | 0.0001177 | TRUE | TRUE |
| GTF2IRD1 | -0.729727988 | 7.88459E-15 | -0.128365915664611 | 0.670448251792612 | -1 | TRUE | FALSE | 1 | Hahn_only | -0.831 | 0.00001282 | TRUE | TRUE |
| TRMT2B | -0.351603993 | 0.00000000525834 | -0.102777846116155 | 0.670448251792612 | -1 | TRUE | FALSE | 1 | Hahn_only | -0.063 | 0.3636 | TRUE | FALSE |
| ANXA1 | -0.277993105 | 0.024101117 | -0.192847504523772 | 0.646486904113617 | -1 | TRUE | FALSE | 1 | Hahn_only | 0.129 | 0.5625 | FALSE | FALSE |
| ERCC6L2 | -0.333001386 | 0.00000193655 | -0.0777476026987056 | 0.670751320672615 | -1 | TRUE | FALSE | 1 | Hahn_only | 0.011 | 0.8439 | FALSE | FALSE |
| FAM8A1 | -0.216298079 | 0.000363705 | -0.0937181731125946 | 0.670751320672615 | -1 | TRUE | FALSE | 1 | Hahn_only | -0.072 | 0.6619 | TRUE | FALSE |
| CC2D1B | -0.271016549 | 9.36133E-11 | -0.0868004771535809 | 0.671620753961338 | -1 | TRUE | FALSE | 1 | Hahn_only | -0.143 | 0.02708 | TRUE | TRUE |
| PSPH | 0.296537998 | 0.000951963 | 0.169753090041488 | 0.670901516846577 | 1 | TRUE | FALSE | 1 | Hahn_only | 0.533 | 0.00003715 | TRUE | TRUE |
| C1S | -0.60098979 | 0.00000309021 | -0.225236842190001 | 0.672576237716771 | -1 | TRUE | FALSE | 1 | Hahn_only | -0.615 | 0.0001773 | TRUE | TRUE |
| WASH6P | 0.429454545 | 0.000162503 | 0.24341182540813 | 0.672576237716771 | 1 | TRUE | FALSE | 1 | Hahn_only | | | | FALSE |
| DACT1 | 1.071447054 | 5.25651E-12 | 0.315409540220821 | 0.672886079443914 | 1 | TRUE | FALSE | 1 | Hahn_only | | | | FALSE |
| MRPL10 | 0.208606452 | 0.00000289612 | 0.0851169381962247 | 0.673169702163392 | 1 | TRUE | FALSE | 1 | Hahn_only | 0.197 | 0.3106 | TRUE | FALSE |
| ZNF586 | 0.258311329 | 0.000438545 | 0.0934576055582794 | 0.672799886384618 | 1 | TRUE | FALSE | 1 | Hahn_only | -0.083 | 0.2833 | FALSE | FALSE |
| EID2B | 0.500436973 | 0.000000183123 | 0.277262793561501 | 0.673270364348798 | 1 | TRUE | FALSE | 1 | Hahn_only | 0.204 | 0.1578 | TRUE | FALSE |
| NCOA3 | -0.717718241 | 8.55352E-29 | -0.0623653540387574 | 0.673569295136631 | -1 | TRUE | FALSE | 1 | Hahn_only | -0.36 | 0.0002101 | TRUE | TRUE |
| LYSMD4 | 0.274200569 | 0.0000679875 | 0.158254871595296 | 0.674232601646758 | 1 | TRUE | FALSE | 1 | Hahn_only | 0.14 | 0.102 | TRUE | FALSE |
| YBX1P1 | -0.155992451 | 0.009353514 | -0.164025597023642 | 0.666511384689016 | -1 | TRUE | FALSE | 1 | Hahn_only | | | | FALSE |
| EIF2D | 0.297614253 | 5.73194E-10 | 0.0692612751299593 | 0.676441263541834 | 1 | TRUE | FALSE | 1 | Hahn_only | -0.014 | 0.8476 | FALSE | FALSE |
| RHBDD3 | 0.187788565 | 0.007976012 | 0.192245101171743 | 0.66857787404995 | 1 | TRUE | FALSE | 1 | Hahn_only | -0.293 | 0.0002785 | FALSE | TRUE |
| FOXO1 | -0.547121405 | 4.08243E-21 | -0.079079773665966 | 0.676652774779856 | -1 | TRUE | FALSE | 1 | Hahn_only | -0.742 | 0.0000001356 | TRUE | TRUE |
| TBC1D9 | -0.184043874 | 0.017579758 | -0.114491307278755 | 0.659226524578001 | -1 | TRUE | FALSE | 1 | Hahn_only | 0.323 | 0.01287 | FALSE | TRUE |
| MMRN1 | -0.861849439 | 0.02180152 | -0.881272945147321 | 0.655011539990664 | -1 | TRUE | FALSE | 1 | Hahn_only | -0.286 | 0.6811 | TRUE | FALSE |
| USP30 | 0.161896025 | 0.004296814 | 0.129835568908653 | 0.672559570670624 | 1 | TRUE | FALSE | 1 | Hahn_only | 0.172 | 0.04148 | TRUE | TRUE |
| TRMT44 | -0.151986347 | 0.019064041 | -0.114719792689644 | 0.658202164673668 | -1 | TRUE | FALSE | 1 | Hahn_only | 0.043 | 0.4983 | FALSE | FALSE |
| B4GALNT1 | 0.317749262 | 0.008070627 | 0.30844192786327 | 0.669299344993001 | 1 | TRUE | FALSE | 1 | Hahn_only | 0.069 | 0.8221 | TRUE | FALSE |
| PREB | -0.131289949 | 0.038254799 | -0.111300193814641 | 0.639117716398796 | -1 | TRUE | FALSE | 1 | Hahn_only | -0.021 | 0.8932 | TRUE | FALSE |
| GIMAP2 | 0.691537141 | 0.0000000342856 | 0.183940825500483 | 0.677511790213305 | 1 | TRUE | FALSE | 1 | Hahn_only | 0.858 | 0.00004973 | TRUE | TRUE |
| PARP14 | 0.424408218 | 0.0000606348 | 0.154135122210696 | 0.677522983828836 | 1 | TRUE | FALSE | 1 | Hahn_only | 0.359 | 0.04089 | TRUE | TRUE |
| IL1RAP | 0.336426537 | 0.000295575 | 0.178785406413358 | 0.677511790213305 | 1 | TRUE | FALSE | 1 | Hahn_only | 0.167 | 0.2497 | TRUE | FALSE |
| DIS3L2 | -0.116669534 | 0.004318722 | -0.0737447961363237 | 0.673498843453342 | -1 | TRUE | FALSE | 1 | Hahn_only | -0.032 | 0.5316 | TRUE | FALSE |
| BCL3 | -0.913406598 | 9.44855E-13 | -0.263103198362066 | 0.678208920696404 | -1 | TRUE | FALSE | 1 | Hahn_only | -0.867 | 0.0003248 | TRUE | TRUE |
| MAD2L1 | 0.471373441 | 0.00000010128 | 0.278348064671043 | 0.678699345513924 | 1 | TRUE | FALSE | 1 | Hahn_only | | | | FALSE |
| AC087500.1 | 0.568763861 | 0.0000517957 | 0.190289530490068 | 0.679130940765863 | 1 | TRUE | FALSE | 1 | Hahn_only | 0.399 | 0.0000001507 | TRUE | TRUE |

| gene | hahn_logFC | hahn_padj | meyer_logFC | meyer_FDR | direction | sig_hahn | sig_meyer | n_sig_bulk | sig_source | sc_logFC_pseudobulk | sc_adjP_pseudobulk | sc_same_direction | sc_sig_adjP_lt0.05 |
|---|---|---|---|---|---|---|---|---|---|---|---|---|---|
| PAM16 | 0.566710414 | 0.000877472 | 0.218177446476044 | 0.679130940765863 | 1 | TRUE | FALSE | 1 | Hahn_only | -0.155 | 0.02301 | FALSE | TRUE |
| SELENOH | 0.413384552 | 0.000000309532 | 0.166791585070307 | 0.680286172957976 | 1 | TRUE | FALSE | 1 | Hahn_only | -0.208 | 0.4591 | FALSE | FALSE |
| ALG5 | -0.310243724 | 3.47224E-10 | -0.147988169892969 | 0.680316946545994 | -1 | TRUE | FALSE | 1 | Hahn_only | 0.134 | 0.01864 | FALSE | TRUE |
| PRDM10 | -0.212419903 | 0.002404479 | -0.112524326607834 | 0.678265964798716 | -1 | TRUE | FALSE | 1 | Hahn_only | -0.094 | 0.2217 | TRUE | FALSE |
| AL603750.1 | 0.575246746 | 0.00001175 | 0.284236437067579 | 0.680759377874349 | 1 | TRUE | FALSE | 1 | Hahn_only | | | | FALSE |
| TRPV3 | 0.570208656 | 0.023529068 | 0.465926412317575 | 0.657379510387434 | 1 | TRUE | FALSE | 1 | Hahn_only | -0.189 | 0.4502 | FALSE | FALSE |
| AC027309.2 | 0.169960095 | 0.010126682 | 0.606818036027688 | 0.671189130972633 | 1 | TRUE | FALSE | 1 | Hahn_only | | | | FALSE |
| ZMIZ1 | -0.497428817 | 8.52013E-19 | -0.069195307473841 | 0.68175284562785 | -1 | TRUE | FALSE | 1 | Hahn_only | -0.219 | 0.001122 | TRUE | TRUE |
| CCDC69 | -0.722832033 | 4.15192E-15 | -0.0990316971349503 | 0.681815233470294 | -1 | TRUE | FALSE | 1 | Hahn_only | -0.167 | 0.1336 | TRUE | FALSE |
| ZNF780B | 0.48231484 | 5.22429E-11 | 0.0730687120912996 | 0.681815233470294 | 1 | TRUE | FALSE | 1 | Hahn_only | 0.189 | 0.007296 | TRUE | TRUE |
| MYADML2 | 0.448161558 | 0.003380369 | 0.352910487362 | 0.678940532081991 | 1 | TRUE | FALSE | 1 | Hahn_only | -0.232 | 0.4001 | FALSE | FALSE |
| SLC10A3 | -0.348271649 | 2.97878E-11 | -0.215854473112884 | 0.683279276689041 | -1 | TRUE | FALSE | 1 | Hahn_only | | | | FALSE |
| MTCO3P12 | 0.405461811 | 0.035631878 | 0.352560925935395 | 0.647734778945472 | 1 | TRUE | FALSE | 1 | Hahn_only | | | | FALSE |
| DRAM2 | -0.174601448 | 0.000979067 | -0.111987683700825 | 0.68280624797139 | -1 | TRUE | FALSE | 1 | Hahn_only | -0.101 | 0.2349 | TRUE | FALSE |
| ITFG1 | 0.117530104 | 0.045189719 | 0.0999431130840432 | 0.638631901278962 | 1 | TRUE | FALSE | 1 | Hahn_only | 0.076 | 0.1358 | TRUE | FALSE |
| KCNJ11 | -0.909501144 | 9.0897E-14 | -0.162399168864763 | 0.683860591515678 | -1 | TRUE | FALSE | 1 | Hahn_only | | | | FALSE |
| RAPGEF6 | 0.241071258 | 0.002588823 | 0.208461707669827 | 0.681815233470294 | 1 | TRUE | FALSE | 1 | Hahn_only | 0.09 | 0.05899 | TRUE | FALSE |
| NIP7 | -0.367149337 | 0.00000000260259 | -0.169852976613249 | 0.68441540485125 | -1 | TRUE | FALSE | 1 | Hahn_only | -0.473 | 0.01295 | TRUE | TRUE |
| TSKU | -0.660077612 | 0.0000586652 | -0.308315932331917 | 0.685432348629858 | -1 | TRUE | FALSE | 1 | Hahn_only | -1.004 | 0.001094 | TRUE | TRUE |
| XAF1 | 1.46251526 | 3.00064E-23 | 0.168408660080524 | 0.685871856694333 | 1 | TRUE | FALSE | 1 | Hahn_only | 1.287 | 0.00000004495 | TRUE | TRUE |
| PXDNL | 0.69074685 | 0.000000140902 | 0.0987043280494041 | 0.685871856694333 | 1 | TRUE | FALSE | 1 | Hahn_only | 0.751 | 0.001379 | TRUE | TRUE |
| APOO | 0.224478072 | 0.0000469722 | 0.122504045972049 | 0.685871856694333 | 1 | TRUE | FALSE | 1 | Hahn_only | 0.092 | 0.5809 | TRUE | FALSE |
| PCDHB14 | 0.235759256 | 0.026845849 | 0.158556347418261 | 0.659226524578001 | 1 | TRUE | FALSE | 1 | Hahn_only | 0.235 | 0.2843 | TRUE | FALSE |
| SLC4A7 | -0.736505018 | 5.01544E-12 | -0.142605089704851 | 0.686193254220546 | -1 | TRUE | FALSE | 1 | Hahn_only | -0.307 | 0.0148 | TRUE | TRUE |
| AC018521.5 | 0.490394238 | 6.01846E-10 | 0.16078862198995 | 0.686193254220546 | 1 | TRUE | FALSE | 1 | Hahn_only | 0.93 | 0.003978 | TRUE | TRUE |
| RETREG2 | -0.225526026 | 0.0000000503861 | -0.101166435289646 | 0.686193254220546 | -1 | TRUE | FALSE | 1 | Hahn_only | -0.003 | 0.9923 | TRUE | FALSE |
| BACE1-AS | 0.353943077 | 0.00000000763853 | 0.159981655305377 | 0.686354610805795 | 1 | TRUE | FALSE | 1 | Hahn_only | 0.174 | 0.1583 | TRUE | FALSE |
| AKAP9 | -0.291601561 | 0.001193317 | -0.0647913735622313 | 0.685432348629858 | -1 | TRUE | FALSE | 1 | Hahn_only | -0.038 | 0.6757 | TRUE | FALSE |
| TBX3 | -0.276436928 | 0.023336876 | -0.16438025727679 | 0.663353034262393 | -1 | TRUE | FALSE | 1 | Hahn_only | -0.204 | 0.3728 | TRUE | FALSE |
| AHNAK | -0.503978866 | 0.0000000071585 | -0.0901904956168488 | 0.686885017432323 | -1 | TRUE | FALSE | 1 | Hahn_only | -0.096 | 0.3557 | TRUE | FALSE |
| COMMD8 | 0.180850522 | 0.028631703 | 0.15349063728215 | 0.658490577499129 | 1 | TRUE | FALSE | 1 | Hahn_only | | | | FALSE |
| IMPA2 | -0.542737126 | 0.0000028577 | -0.118763228674923 | 0.687181785761893 | -1 | TRUE | FALSE | 1 | Hahn_only | -0.308 | 0.01663 | TRUE | TRUE |
| TYMP | 0.551529124 | 0.000205726 | 0.209215621414144 | 0.687181785761893 | 1 | TRUE | FALSE | 1 | Hahn_only | 0.138 | 0.4369 | TRUE | FALSE |
| ACADVL | -0.214150395 | 0.004946732 | -0.114331505890395 | 0.68280624797139 | -1 | TRUE | FALSE | 1 | Hahn_only | -1.069 | 0.0000002597 | TRUE | TRUE |
| AC002546.1 | -3.278896819 | 1.96317E-36 | -0.334440107907063 | 0.687860089060951 | -1 | TRUE | FALSE | 1 | Hahn_only | -1.793 | 2.307E-10 | TRUE | TRUE |
| SLC7A6 | -0.542442623 | 0.0000000601947 | -0.072315661703786 | 0.68804486199558 | -1 | TRUE | FALSE | 1 | Hahn_only | -0.823 | 0.0000352 | TRUE | TRUE |
| CLMN | -0.472765388 | 0.0000888363 | -0.161097635831946 | 0.68804486199558 | -1 | TRUE | FALSE | 1 | Hahn_only | -0.466 | 0.006245 | TRUE | TRUE |
| ZNF571-AS1 | 0.429863832 | 0.001578658 | 0.225921591666758 | 0.686713560251227 | 1 | TRUE | FALSE | 1 | Hahn_only | | | | FALSE |
| PIP4K2C | -0.16790481 | 0.001330012 | -0.113405779115418 | 0.687167951434991 | -1 | TRUE | FALSE | 1 | Hahn_only | 0.238 | 0.03905 | FALSE | TRUE |
| PNKP | 0.196060141 | 0.007358319 | 0.0923894527136071 | 0.68280624797139 | 1 | TRUE | FALSE | 1 | Hahn_only | -0.099 | 0.2027 | FALSE | FALSE |
| ZSCAN5A | -0.252742773 | 0.000271981 | -0.15311173915542 | 0.690114691060708 | -1 | TRUE | FALSE | 1 | Hahn_only | 0.029 | 0.6481 | FALSE | FALSE |
| MRRF | -0.24820507 | 0.00000013119 | -0.0995195234604467 | 0.691223669268658 | -1 | TRUE | FALSE | 1 | Hahn_only | -0.188 | 0.007574 | TRUE | TRUE |
| AC005261.1 | -0.130552675 | 0.005699874 | -0.409013365185943 | 0.685871856694333 | -1 | TRUE | FALSE | 1 | Hahn_only | -0.086 | 0.4247 | TRUE | FALSE |
| ULK4 | 1.625199215 | 1.53534E-16 | 0.15156588105316 | 0.691676051667177 | 1 | TRUE | FALSE | 1 | Hahn_only | 0.425 | 0.00001628 | TRUE | TRUE |
| THRA | -0.276759106 | 0.0000012375 | -0.0850743842906719 | 0.691676051667177 | -1 | TRUE | FALSE | 1 | Hahn_only | -0.013 | 0.9206 | TRUE | FALSE |
| DHCR7 | -0.499786282 | 2.43807E-10 | -0.152529665667746 | 0.691908021195776 | -1 | TRUE | FALSE | 1 | Hahn_only | -0.188 | 0.5051 | TRUE | FALSE |
| ULK1 | -0.243309138 | 0.00295445 | -0.102736189922516 | 0.688956017437438 | -1 | TRUE | FALSE | 1 | Hahn_only | -0.205 | 0.04384 | TRUE | TRUE |
| RECQL5 | 0.496352542 | 1.63513E-14 | 0.103230391329683 | 0.692265089109341 | 1 | TRUE | FALSE | 1 | Hahn_only | 0.199 | 0.02986 | TRUE | TRUE |
| SLCO4A1 | -3.770040979 | 1.51373E-92 | -0.375186204436474 | 0.692367034509189 | -1 | TRUE | FALSE | 1 | Hahn_only | -2.421 | 3.121E-10 | TRUE | TRUE |
| TMEM231 | 0.626671641 | 3.00258E-19 | 0.181535706317838 | 0.692367034509189 | 1 | TRUE | FALSE | 1 | Hahn_only | 0.374 | 0.009507 | TRUE | TRUE |
| TOPORS | -0.335611482 | 1.44431E-11 | -0.0637091929804107 | 0.692367034509189 | -1 | TRUE | FALSE | 1 | Hahn_only | -0.14 | 0.06696 | TRUE | FALSE |
| TRIM22 | 0.6740095 | 0.00000000204707 | 0.122561386960052 | 0.692367034509189 | 1 | TRUE | FALSE | 1 | Hahn_only | 0.536 | 0.001697 | TRUE | TRUE |
| TPT1 | -0.211604385 | 0.000000533868 | -0.0690982277538352 | 0.692367034509189 | -1 | TRUE | FALSE | 1 | Hahn_only | -0.363 | 0.1833 | TRUE | FALSE |
| PPWD1 | 0.299582807 | 0.000000552251 | 0.0709653073032385 | 0.692367034509189 | 1 | TRUE | FALSE | 1 | Hahn_only | 0.1 | 0.07592 | TRUE | FALSE |
| SCFD2 | -0.186271248 | 0.005413635 | -0.115679198822109 | 0.686993252345731 | -1 | TRUE | FALSE | 1 | Hahn_only | -0.141 | 0.07054 | TRUE | FALSE |
| ATIC | -0.270481729 | 0.0000594254 | -0.105795158081468 | 0.692367034509189 | -1 | TRUE | FALSE | 1 | Hahn_only | -0.28 | 0.01146 | TRUE | TRUE |

| gene | hahn_logFC | hahn_padj | meyer_logFC | meyer_FDR | direction | sig_hahn | sig_meyer | n_sig_bulk | sig_source | sc_logFC_pseudobulk | sc_adjP_pseudobulk | sc_same_direction | sc_sig_adjP_lt0.05 |
|---|---|---|---|---|---|---|---|---|---|---|---|---|---|
| TRIP4 | 0.115621815 | 0.011615899 | 0.109810080636298 | 0.680821631593338 | 1 | TRUE | FALSE | 1 | Hahn_only | 0.062 | 0.1943 | TRUE | FALSE |
| GAL3ST3 | 0.770042541 | 0.000827391 | 0.408322156752646 | 0.691713595905037 | 1 | TRUE | FALSE | 1 | Hahn_only | | | | FALSE |
| TMC7 | 0.426650855 | 0.000101965 | 0.228462142495587 | 0.692890774859938 | 1 | TRUE | FALSE | 1 | Hahn_only | 0.583 | 0.000736 | TRUE | TRUE |
| CFAP77 | -1.304033352 | 6.45109E-17 | -0.364363590285605 | 0.69328372204935 | -1 | TRUE | FALSE | 1 | Hahn_only | -0.663 | 0.001684 | TRUE | TRUE |
| SYBU | -0.530408394 | 0.00000135579 | -0.23045733677523 | 0.69328372204935 | -1 | TRUE | FALSE | 1 | Hahn_only | -0.23 | 0.2312 | TRUE | FALSE |
| DYNC2LI1 | 0.548609778 | 1.0508E-14 | 0.136866647696017 | 0.693361209901328 | 1 | TRUE | FALSE | 1 | Hahn_only | 0.37 | 0.0000266 | TRUE | TRUE |
| NPHP1 | 0.318309774 | 0.000224161 | 0.11898426998117 | 0.693361209901328 | 1 | TRUE | FALSE | 1 | Hahn_only | 0.53 | 0.000009597 | TRUE | TRUE |
| WDR74 | -0.187379403 | 0.000471291 | -0.123059093003469 | 0.693361209901328 | -1 | TRUE | FALSE | 1 | Hahn_only | -0.165 | 0.2237 | TRUE | FALSE |
| NUTM2D | 0.593066956 | 0.00000757248 | 0.410566397361183 | 0.693836861701091 | 1 | TRUE | FALSE | 1 | Hahn_only | -0.202 | 0.3849 | FALSE | FALSE |
| ENDOD1 | -0.528977697 | 3.90266E-11 | -0.135539795696223 | 0.693880171595487 | -1 | TRUE | FALSE | 1 | Hahn_only | 0.159 | 0.3252 | FALSE | FALSE |
| IGFBP4 | -0.65785208 | 1.08003E-12 | -0.134371719139816 | 0.693930850015891 | -1 | TRUE | FALSE | 1 | Hahn_only | -0.6 | 0.002147 | TRUE | TRUE |
| AC096564.1 | -0.344546209 | 0.001911373 | -0.25544253198375 | 0.692367034509189 | -1 | TRUE | FALSE | 1 | Hahn_only | -0.291 | 0.01415 | TRUE | TRUE |
| ZBTB22 | 0.175074854 | 0.000925129 | 0.143246061955005 | 0.693361209901328 | 1 | TRUE | FALSE | 1 | Hahn_only | | | | FALSE |
| TATDN2 | -0.32794573 | 1.27499E-10 | -0.120637439737951 | 0.694371202975572 | -1 | TRUE | FALSE | 1 | Hahn_only | 0.013 | 0.8745 | FALSE | FALSE |
| BCDIN3D-AS1 | 0.797360699 | 6.92352E-18 | 0.225209822027961 | 0.694982073408459 | 1 | TRUE | FALSE | 1 | Hahn_only | 0.483 | 0.005841 | TRUE | TRUE |
| DDX27 | -0.140253477 | 0.002440827 | -0.0739309678882067 | 0.692610973221276 | -1 | TRUE | FALSE | 1 | Hahn_only | -0.117 | 0.07613 | TRUE | FALSE |
| COPS4 | 0.11142176 | 0.018096065 | 0.0711755449157859 | 0.676971808204634 | 1 | TRUE | FALSE | 1 | Hahn_only | 0.05 | 0.3367 | TRUE | FALSE |
| RWDD2B | 0.165964769 | 0.037136052 | 0.128877457004323 | 0.658201725524518 | 1 | TRUE | FALSE | 1 | Hahn_only | 0.337 | 0.006461 | TRUE | TRUE |
| DNAL4 | 0.559111791 | 4.01277E-24 | 0.186014114681056 | 0.695706172091017 | 1 | TRUE | FALSE | 1 | Hahn_only | | | | FALSE |
| SLC25A13 | -0.611440983 | 5.57896E-19 | -0.110269584969788 | 0.695767435323363 | -1 | TRUE | FALSE | 1 | Hahn_only | -0.536 | 0.000000001961 | TRUE | TRUE |
| P2RX6 | 1.63873728 | 8.10764E-15 | 0.45102163565829 | 0.695874077720575 | 1 | TRUE | FALSE | 1 | Hahn_only | 1.397 | 0.00009571 | TRUE | TRUE |
| SNUPN | 0.270750936 | 0.00000014401 | 0.119998402952695 | 0.696275794710565 | 1 | TRUE | FALSE | 1 | Hahn_only | 0.176 | 0.009375 | TRUE | TRUE |
| COG6 | 0.193199114 | 0.003062342 | 0.0831046749538899 | 0.693361209901328 | 1 | TRUE | FALSE | 1 | Hahn_only | 0.372 | 0.0000001258 | TRUE | TRUE |
| RRN3 | -0.214788698 | 0.011941652 | -0.135081302990289 | 0.6845902156534 | -1 | TRUE | FALSE | 1 | Hahn_only | -0.322 | 0.00003407 | TRUE | TRUE |
| HGS | -0.122940345 | 0.024174814 | -0.0752794754791839 | 0.672576237716771 | -1 | TRUE | FALSE | 1 | Hahn_only | -0.17 | 0.02056 | TRUE | TRUE |
| IKZF1 | 0.753267373 | 0.004660069 | 0.269489266089532 | 0.69328372204935 | 1 | TRUE | FALSE | 1 | Hahn_only | 0.544 | 0.02038 | TRUE | TRUE |
| GGNBP2 | -0.20047565 | 0.0000000183531 | -0.0654396692449633 | 0.698220040287711 | -1 | TRUE | FALSE | 1 | Hahn_only | -0.348 | 0.000000005549 | TRUE | TRUE |
| PLXNC1 | 1.033017906 | 0.00000000467673 | 0.159456536310581 | 0.698226874846638 | 1 | TRUE | FALSE | 1 | Hahn_only | 0.29 | 0.006193 | TRUE | TRUE |
| UTP18 | -0.307752931 | 0.00000810873 | -0.100718154523041 | 0.698226874846638 | -1 | TRUE | FALSE | 1 | Hahn_only | -0.231 | 0.0007671 | TRUE | TRUE |
| TUSC3 | 0.18056484 | 0.021152739 | 0.0975474647626297 | 0.677130810677429 | 1 | TRUE | FALSE | 1 | Hahn_only | 0.149 | 0.1546 | TRUE | FALSE |
| SH2D4A | 0.367117118 | 0.011311003 | 0.305283339039702 | 0.686993252345731 | 1 | TRUE | FALSE | 1 | Hahn_only | 0.375 | 0.00333 | TRUE | TRUE |
| DENR | 0.134978894 | 0.000353192 | 0.0759654295515998 | 0.698226874846638 | 1 | TRUE | FALSE | 1 | Hahn_only | 0.159 | 0.007725 | TRUE | TRUE |
| HERC2P9 | -0.393908313 | 0.006099706 | -0.130171661586091 | 0.692791056708616 | -1 | TRUE | FALSE | 1 | Hahn_only | | | | FALSE |
| METTL7A | -0.713102657 | 6.92412E-10 | -0.14966163054403 | 0.698920553888952 | -1 | TRUE | FALSE | 1 | Hahn_only | -1.33 | 0.0000000235 | TRUE | TRUE |
| NUP214 | -0.262466939 | 0.000000731007 | -0.0597677180619371 | 0.698920553888952 | -1 | TRUE | FALSE | 1 | Hahn_only | -0.044 | 0.3707 | TRUE | FALSE |
| SPCS1 | 0.180954918 | 0.000152683 | 0.0934014494896972 | 0.698920553888952 | 1 | TRUE | FALSE | 1 | Hahn_only | -0.085 | 0.6943 | FALSE | FALSE |
| PPIEL | 0.796798011 | 0.000033871 | 0.256238664299338 | 0.699457741136522 | 1 | TRUE | FALSE | 1 | Hahn_only | | | | FALSE |
| MTMR14 | -0.662782147 | 1.77268E-18 | -0.105741125255367 | 0.699572578398901 | -1 | TRUE | FALSE | 1 | Hahn_only | -0.285 | 0.001653 | TRUE | TRUE |
| RPA1 | 0.223441825 | 0.002378105 | 0.0867513339501526 | 0.697237874720963 | 1 | TRUE | FALSE | 1 | Hahn_only | 0.171 | 0.01703 | TRUE | TRUE |
| SNTB1 | 0.565862393 | 0.0000000537935 | 0.137104794964903 | 0.69987491039399 | 1 | TRUE | FALSE | 1 | Hahn_only | 0.724 | 0.00004882 | TRUE | TRUE |
| ANKRD46 | 0.114241572 | 0.044238024 | 0.134660328273126 | 0.655742458342519 | 1 | TRUE | FALSE | 1 | Hahn_only | 0.253 | 0.000195 | TRUE | TRUE |
| HMBOX1 | 0.241508496 | 0.000548665 | 0.0759364780840705 | 0.699457741136522 | 1 | TRUE | FALSE | 1 | Hahn_only | 0.248 | 0.001771 | TRUE | TRUE |
| C16orf91 | 0.14002303 | 0.0445301 | 0.305025232100634 | 0.65567935384267 | 1 | TRUE | FALSE | 1 | Hahn_only | | | | FALSE |
| CYB5A | 0.463736654 | 1.48523E-13 | 0.126022494078146 | 0.700211012264561 | 1 | TRUE | FALSE | 1 | Hahn_only | 0.017 | 0.9423 | TRUE | FALSE |
| UBE2E3 | -0.15963195 | 0.000274156 | -0.0933857260903069 | 0.700211012264561 | -1 | TRUE | FALSE | 1 | Hahn_only | -0.102 | 0.07208 | TRUE | FALSE |
| ITGB1BP2 | 0.231969498 | 0.001660314 | 0.133981629772793 | 0.699457741136522 | 1 | TRUE | FALSE | 1 | Hahn_only | 0.135 | 0.6394 | TRUE | FALSE |
| SOAT1 | -0.428895711 | 2.68787E-16 | -0.116330456642066 | 0.70112770298151 | -1 | TRUE | FALSE | 1 | Hahn_only | -0.361 | 0.0003626 | TRUE | TRUE |
| PLP2 | -0.70668027 | 1.64773E-11 | -0.142297898066508 | 0.701133989937669 | -1 | TRUE | FALSE | 1 | Hahn_only | -0.684 | 0.02895 | TRUE | TRUE |
| RAC1 | -0.210069472 | 0.00000000132704 | -0.0576081605202884 | 0.701133989937669 | -1 | TRUE | FALSE | 1 | Hahn_only | -0.202 | 0.003491 | TRUE | TRUE |
| WDTC1 | -0.132696609 | 0.001737802 | -0.0732788447672109 | 0.699439839810614 | -1 | TRUE | FALSE | 1 | Hahn_only | -0.117 | 0.00987 | TRUE | TRUE |
| HVCN1 | -0.324455514 | 0.023066232 | -0.159391123676971 | 0.678208920696404 | -1 | TRUE | FALSE | 1 | Hahn_only | -0.02 | 0.8548 | TRUE | FALSE |
| NFATC4 | -0.314359714 | 0.001599092 | -0.128851596818158 | 0.700211012264561 | -1 | TRUE | FALSE | 1 | Hahn_only | -0.571 | 0.004599 | TRUE | TRUE |
| DUSP1 | -1.476867511 | 3.30286E-14 | -0.349518745660985 | 0.70199831219636 | -1 | TRUE | FALSE | 1 | Hahn_only | -1.805 | 0.0003561 | TRUE | TRUE |
| TMEM135 | -0.411487867 | 0.00000024296 | -0.118493066995123 | 0.702030490537198 | -1 | TRUE | FALSE | 1 | Hahn_only | -0.348 | 0.02343 | TRUE | TRUE |
| COX8A | 0.260000642 | 0.000933411 | 0.120799472930628 | 0.70112770298151 | 1 | TRUE | FALSE | 1 | Hahn_only | | | | FALSE |
| CCDC40 | 0.282659911 | 0.008396879 | 0.156564849189852 | 0.694371202975572 | 1 | TRUE | FALSE | 1 | Hahn_only | -0.065 | 0.5692 | FALSE | FALSE |

| gene | hahn_logFC | hahn_padj | meyer_logFC | meyer_FDR | direction | sig_hahn | sig_meyer | n_sig_bulk | sig_source | sc_logFC_pseudobulk | sc_adjP_pseudobulk | sc_same_direction | sc_sig_adjP_lt0.05 |
|---|---|---|---|---|---|---|---|---|---|---|---|---|---|
| FOXJ2 | -0.400955488 | 5.35261E-12 | -0.0689881397877088 | 0.70315568306449 | -1 | TRUE | FALSE | 1 | Hahn_only | -0.183 | 0.005288 | TRUE | TRUE |
| UNC5B | 0.269422079 | 0.004759582 | 0.149646794586309 | 0.698543839355288 | 1 | TRUE | FALSE | 1 | Hahn_only | 0.49 | 0.003853 | TRUE | TRUE |
| CNDP2 | -0.226625393 | 0.000224995 | -0.0828577076709434 | 0.70315568306449 | -1 | TRUE | FALSE | 1 | Hahn_only | -0.361 | 0.001684 | TRUE | TRUE |
| DZIP3 | 0.282235051 | 0.0000186597 | 0.0763305625394005 | 0.704079796318806 | 1 | TRUE | FALSE | 1 | Hahn_only | 0.611 | 0.00000000272 | TRUE | TRUE |
| ZNF2 | 0.392229759 | 0.0000000016593 | 0.158325855180557 | 0.704184224291938 | 1 | TRUE | FALSE | 1 | Hahn_only | 0.144 | 0.1493 | TRUE | FALSE |
| ZSCAN26 | 0.551585229 | 1.24686E-27 | 0.10749841622565 | 0.70424698520143 | 1 | TRUE | FALSE | 1 | Hahn_only | 0.303 | 0.0003494 | TRUE | TRUE |
| KCTD12 | -0.865160396 | 1.67793E-19 | -0.105833540840202 | 0.704282736950902 | -1 | TRUE | FALSE | 1 | Hahn_only | -0.97 | 0.0001766 | TRUE | TRUE |
| SETD5 | -0.220425759 | 0.000123848 | -0.0519367752755911 | 0.704184224291938 | -1 | TRUE | FALSE | 1 | Hahn_only | -0.003 | 0.9588 | TRUE | FALSE |
| GUCD1 | -0.689627696 | 2.33135E-23 | -0.107659164029405 | 0.704686680039667 | -1 | TRUE | FALSE | 1 | Hahn_only | -0.568 | 0.00002506 | TRUE | TRUE |
| SOX5 | -0.612970997 | 0.00000855347 | -0.23706200736854 | 0.704686680039667 | -1 | TRUE | FALSE | 1 | Hahn_only | -0.451 | 0.01763 | TRUE | TRUE |
| ZNF441 | 0.631938668 | 1.36671E-13 | 0.0960081997682079 | 0.704909780537092 | 1 | TRUE | FALSE | 1 | Hahn_only | 0.416 | 0.0001468 | TRUE | TRUE |
| BAG6 | -0.263530866 | 1.72948E-10 | -0.0642082725647493 | 0.704909780537092 | -1 | TRUE | FALSE | 1 | Hahn_only | -0.398 | 0.0000001115 | TRUE | TRUE |
| OAZ2 | 0.516612956 | 1.21341E-24 | 0.0684619880558475 | 0.705017604073004 | 1 | TRUE | FALSE | 1 | Hahn_only | -0.071 | 0.4824 | FALSE | FALSE |
| NDUFAF8 | 0.295802816 | 0.0000326264 | 0.110384239587681 | 0.70625565420669 | 1 | TRUE | FALSE | 1 | Hahn_only | -0.047 | 0.7101 | FALSE | FALSE |
| EIF2S2P4 | -0.202246893 | 0.006972219 | -0.5571430224751 | 0.699457741136522 | -1 | TRUE | FALSE | 1 | Hahn_only | | | | FALSE |
| CNOT10 | -0.127186495 | 0.00208991 | -0.0872577006612012 | 0.704416231658487 | -1 | TRUE | FALSE | 1 | Hahn_only | 0.069 | 0.1223 | FALSE | FALSE |
| FMO4 | 0.853996889 | 2.12751E-15 | 0.18210929631397 | 0.706537667205882 | 1 | TRUE | FALSE | 1 | Hahn_only | 0.793 | 0.0000002961 | TRUE | TRUE |
| PTPRC | 1.133503437 | 0.000000400886 | 0.210527548131863 | 0.706728585358116 | 1 | TRUE | FALSE | 1 | Hahn_only | 0.523 | 0.03339 | TRUE | TRUE |
| PAQR5 | -1.079027852 | 0.00000204543 | -0.626012491454965 | 0.706728585358116 | -1 | TRUE | FALSE | 1 | Hahn_only | -0.552 | 0.01186 | TRUE | TRUE |
| AF111167.2 | 0.437284757 | 0.00000224579 | 0.116605997869668 | 0.706728585358116 | 1 | TRUE | FALSE | 1 | Hahn_only | | | | FALSE |
| PEX3 | 0.280339975 | 0.00000000641065 | 0.0945928639274576 | 0.706746606412638 | 1 | TRUE | FALSE | 1 | Hahn_only | 0.367 | 0.0000002115 | TRUE | TRUE |
| NT5M | 0.407698824 | 0.000004242 | 0.207800045352553 | 0.706910590205351 | 1 | TRUE | FALSE | 1 | Hahn_only | 0.31 | 0.0504 | TRUE | FALSE |
| ZNF433 | 0.270067411 | 0.000209861 | 0.156473256368122 | 0.706728585358116 | 1 | TRUE | FALSE | 1 | Hahn_only | -0.251 | 0.004425 | FALSE | TRUE |
| MAFB | -0.587711893 | 0.000386867 | -0.202957801044488 | 0.706728585358116 | -1 | TRUE | FALSE | 1 | Hahn_only | -0.949 | 0.0007958 | TRUE | TRUE |
| ZNF627 | 0.319912441 | 0.00000000101671 | 0.103412896801438 | 0.707152183012241 | 1 | TRUE | FALSE | 1 | Hahn_only | 0.275 | 0.0004757 | TRUE | TRUE |
| NPC1 | -0.755303436 | 3.2781E-27 | -0.102009645089281 | 0.708659184549845 | -1 | TRUE | FALSE | 1 | Hahn_only | -0.355 | 0.0000003173 | TRUE | TRUE |
| ANGPTL2 | -0.754689661 | 2.4606E-12 | -0.146058171190732 | 0.708887455382352 | -1 | TRUE | FALSE | 1 | Hahn_only | -0.354 | 0.01862 | TRUE | TRUE |
| SMYD5 | 0.229818181 | 0.000276503 | 0.120647915212422 | 0.708649745092423 | 1 | TRUE | FALSE | 1 | Hahn_only | 0.172 | 0.1369 | TRUE | FALSE |
| NCS1 | 0.326502283 | 0.02381629 | 0.314557604985323 | 0.68516423745881 | 1 | TRUE | FALSE | 1 | Hahn_only | 0.191 | 0.3927 | TRUE | FALSE |
| GON7 | -0.159831557 | 0.031019366 | -0.188345706913805 | 0.678265964798716 | -1 | TRUE | FALSE | 1 | Hahn_only | 0.224 | 0.1294 | FALSE | FALSE |
| AC129507.1 | -0.869163473 | 0.0000000168693 | -0.233148676765576 | 0.709496725931919 | -1 | TRUE | FALSE | 1 | Hahn_only | -0.179 | 0.4168 | TRUE | FALSE |
| ZNF155 | 0.172264554 | 0.026973347 | 0.156444109350948 | 0.68280624797139 | 1 | TRUE | FALSE | 1 | Hahn_only | 0.019 | 0.8113 | TRUE | FALSE |
| ATXN1 | 0.148593364 | 0.027174605 | 0.0619627785499279 | 0.68280624797139 | 1 | TRUE | FALSE | 1 | Hahn_only | 0.369 | 0.00000004397 | TRUE | TRUE |
| YTHDF1 | -0.146346564 | 0.0000144955 | -0.0593107823257639 | 0.710028598706912 | -1 | TRUE | FALSE | 1 | Hahn_only | -0.12 | 0.07935 | TRUE | FALSE |
| CASK | -0.422193824 | 2.9819E-18 | -0.0838689381260454 | 0.710586110899259 | -1 | TRUE | FALSE | 1 | Hahn_only | 0.08 | 0.1817 | FALSE | FALSE |
| OAS1 | 1.488205044 | 2.21498E-17 | 0.299127333250072 | 0.71068977998333 | 1 | TRUE | FALSE | 1 | Hahn_only | 0.654 | 0.005432 | TRUE | TRUE |
| CEP152 | -0.266516068 | 0.028896791 | -0.182104341164022 | 0.681815233470294 | -1 | TRUE | FALSE | 1 | Hahn_only | 0 | 0.999 | FALSE | FALSE |
| GHITM | 0.107209452 | 0.040407472 | 0.0815376574275134 | 0.67036088651691 | 1 | TRUE | FALSE | 1 | Hahn_only | -0.622 | 0.004993 | FALSE | TRUE |
| SMOC2 | 1.219972398 | 8.02521E-24 | 0.16533122835017 | 0.711146758236956 | 1 | TRUE | FALSE | 1 | Hahn_only | 1.484 | 0.00000149 | TRUE | TRUE |
| AC012306.2 | 0.650217878 | 6.83654E-14 | 0.25796531784006 | 0.711310808685117 | 1 | TRUE | FALSE | 1 | Hahn_only | | | | FALSE |
| MAFF | -2.295262379 | 5.16879E-25 | -0.538186371543045 | 0.711702616028944 | -1 | TRUE | FALSE | 1 | Hahn_only | -0.71 | 0.00006736 | TRUE | TRUE |
| MCMBP | -0.347978393 | 2.16911E-19 | -0.077962777907232 | 0.711702616028944 | -1 | TRUE | FALSE | 1 | Hahn_only | -0.073 | 0.2809 | TRUE | FALSE |
| PLIN2 | -1.504353278 | 1.16652E-26 | -0.143464856031411 | 0.711702616028944 | -1 | TRUE | FALSE | 1 | Hahn_only | -1.531 | 0.000000002277 | TRUE | TRUE |
| PFDN4 | 0.426531206 | 0.00000000947771 | 0.137548976438998 | 0.711702616028944 | 1 | TRUE | FALSE | 1 | Hahn_only | 0.173 | 0.05921 | TRUE | FALSE |
| CACNA2D2 | 0.647972905 | 0.000000270677 | 0.200926847818166 | 0.711702616028944 | 1 | TRUE | FALSE | 1 | Hahn_only | 0.919 | 0.0000003675 | TRUE | TRUE |
| AC110079.1 | 0.329955821 | 0.00867024 | 0.140478423568708 | 0.703161206017525 | 1 | TRUE | FALSE | 1 | Hahn_only | | | | FALSE |
| ANAPC5 | -0.096909525 | 0.000142741 | -0.0486218416427074 | 0.711702616028944 | -1 | TRUE | FALSE | 1 | Hahn_only | 0.06 | 0.365 | FALSE | FALSE |
| ZC3HC1 | 0.1696603 | 0.0000453123 | 0.117702959312608 | 0.711972019786271 | 1 | TRUE | FALSE | 1 | Hahn_only | -0.054 | 0.3874 | FALSE | FALSE |
| CDC25A | 0.53729685 | 0.001051404 | 0.487302143741134 | 0.711702616028944 | 1 | TRUE | FALSE | 1 | Hahn_only | | | | FALSE |
| FUT1 | -0.373743885 | 0.005335885 | -0.237779058372372 | 0.707666438137676 | -1 | TRUE | FALSE | 1 | Hahn_only | | | | FALSE |
| MNAT1 | 0.149354342 | 0.006457703 | 0.0759316715597998 | 0.707431676948095 | 1 | TRUE | FALSE | 1 | Hahn_only | -0.012 | 0.835 | FALSE | FALSE |
| TMEM205 | 0.123889448 | 0.046073094 | 0.119819707725623 | 0.668175433993059 | 1 | TRUE | FALSE | 1 | Hahn_only | | | | FALSE |
| C2orf69 | -0.482808331 | 1.88531E-15 | -0.104559628812816 | 0.714272742827778 | -1 | TRUE | FALSE | 1 | Hahn_only | 0.047 | 0.4263 | FALSE | FALSE |
| DENND4C | -0.459796618 | 6.68291E-10 | -0.0573042851370638 | 0.714363258957167 | -1 | TRUE | FALSE | 1 | Hahn_only | -0.044 | 0.4252 | TRUE | FALSE |
| ZNF671 | 0.303072783 | 0.0000000444721 | 0.125776757603905 | 0.714363258957167 | 1 | TRUE | FALSE | 1 | Hahn_only | -0.053 | 0.5686 | FALSE | FALSE |
| CCDC8 | 0.303191222 | 0.00000460758 | 0.10269711942245 | 0.714363258957167 | 1 | TRUE | FALSE | 1 | Hahn_only | 0.205 | 0.09821 | TRUE | FALSE |

| gene | hahn_logFC | hahn_padj | meyer_logFC | meyer_FDR | direction | sig_hahn | sig_meyer | n_sig_bulk | sig_source | sc_logFC_pseudobulk | sc_adjP_pseudobulk | sc_same_direction | sc_sig_adjP_lt0.05 |
|---|---|---|---|---|---|---|---|---|---|---|---|---|---|
| SLTM | -0.377235482 | 2.87542E-12 | -0.0545812913528636 | 0.714501900128509 | -1 | TRUE | FALSE | 1 | Hahn_only | -0.017 | 0.7921 | TRUE | FALSE |
| YTHDC2 | -0.266153628 | 0.00028195 | -0.0751467562865173 | 0.714363258957167 | -1 | TRUE | FALSE | 1 | Hahn_only | -0.092 | 0.0312 | TRUE | TRUE |
| RRP1 | -0.191460995 | 0.000278535 | -0.116550539787656 | 0.715438911725833 | -1 | TRUE | FALSE | 1 | Hahn_only | -0.012 | 0.9311 | TRUE | FALSE |
| CD320 | -0.22343732 | 0.01155051 | -0.147319422632667 | 0.704686680039667 | -1 | TRUE | FALSE | 1 | Hahn_only | 0.149 | 0.4206 | FALSE | FALSE |
| PCCB | 0.297188817 | 0.00000678237 | 0.0776899626677775 | 0.71630779218873 | 1 | TRUE | FALSE | 1 | Hahn_only | 0.147 | 0.05057 | TRUE | FALSE |
| EIF5AL1 | -0.293918823 | 0.0000439887 | -0.518770456219037 | 0.71630779218873 | -1 | TRUE | FALSE | 1 | Hahn_only | | | | FALSE |
| NACAD | -0.506976995 | 0.000259442 | -0.196135305634838 | 0.716327534305448 | -1 | TRUE | FALSE | 1 | Hahn_only | | | | FALSE |
| ARRDC2 | -1.409621658 | 2.3253E-48 | -0.182014646566636 | 0.716727926819177 | -1 | TRUE | FALSE | 1 | Hahn_only | -0.732 | 0.0000001466 | TRUE | TRUE |
| APLN | 0.903285993 | 0.0000000619362 | 0.18820395589718 | 0.716792941432429 | 1 | TRUE | FALSE | 1 | Hahn_only | | | | FALSE |
| AGTR1 | -1.35403237 | 3.93447E-15 | -0.307867317869157 | 0.717377296050335 | -1 | TRUE | FALSE | 1 | Hahn_only | -1.035 | 0.00002331 | TRUE | TRUE |
| CROCCP2 | 0.799818508 | 0.0000000289263 | 0.18392940486415 | 0.717377296050335 | 1 | TRUE | FALSE | 1 | Hahn_only | | | | FALSE |
| SERAC1 | -0.183757691 | 0.002388815 | -0.14073826901031 | 0.715017485294357 | -1 | TRUE | FALSE | 1 | Hahn_only | -0.161 | 0.109 | TRUE | FALSE |
| DDX39B | 0.41425246 | 0.004459642 | 0.0724381425414088 | 0.713044113425164 | 1 | TRUE | FALSE | 1 | Hahn_only | -0.094 | 0.08693 | FALSE | FALSE |
| GNA14 | 0.343326035 | 0.031745948 | 0.272947843958159 | 0.685808929060071 | 1 | TRUE | FALSE | 1 | Hahn_only | 1.098 | 0.00008081 | TRUE | TRUE |
| GPR173 | 0.632424101 | 0.000331072 | 0.291012482379041 | 0.718567299442798 | 1 | TRUE | FALSE | 1 | Hahn_only | 0.279 | 0.07042 | TRUE | FALSE |
| LRP10 | -0.436741728 | 1.37889E-16 | -0.0917880945009463 | 0.719611913543618 | -1 | TRUE | FALSE | 1 | Hahn_only | -0.55 | 0.005658 | TRUE | TRUE |
| SLAIN1 | 0.205429847 | 0.025218783 | 0.161447950112448 | 0.694982073408459 | 1 | TRUE | FALSE | 1 | Hahn_only | 0.561 | 0.00002327 | TRUE | TRUE |
| TMOD3 | -0.164648639 | 0.017098218 | -0.090104746543916 | 0.703197071549019 | -1 | TRUE | FALSE | 1 | Hahn_only | 0.157 | 0.09048 | FALSE | FALSE |
| SMS | 0.426487155 | 6.10152E-10 | 0.07574703648545 | 0.720765904595288 | 1 | TRUE | FALSE | 1 | Hahn_only | 0.283 | 0.0002367 | TRUE | TRUE |
| GTF2E1 | 0.144664952 | 0.002938717 | 0.121466197315793 | 0.717994529651349 | 1 | TRUE | FALSE | 1 | Hahn_only | 0.051 | 0.6833 | TRUE | FALSE |
| TRIM52-AS1 | -0.822296097 | 3.61528E-10 | -0.241043116598255 | 0.721294733860536 | -1 | TRUE | FALSE | 1 | Hahn_only | | | | FALSE |
| SFRP4 | 2.487476748 | 1.38993E-16 | 0.555381903526729 | 0.721648001270937 | 1 | TRUE | FALSE | 1 | Hahn_only | 0.499 | 0.000178 | TRUE | TRUE |
| EPHB4 | -0.651878154 | 9.35432E-15 | -0.0818107163866007 | 0.721648001270937 | -1 | TRUE | FALSE | 1 | Hahn_only | -0.1 | 0.6598 | TRUE | FALSE |
| CSRP2 | -0.334560054 | 0.007649953 | -0.178590071116987 | 0.714363258957167 | -1 | TRUE | FALSE | 1 | Hahn_only | -0.193 | 0.2159 | TRUE | FALSE |
| AL136366.1 | 0.654830499 | 0.000000680234 | 0.287598197646523 | 0.722035311199033 | 1 | TRUE | FALSE | 1 | Hahn_only | 0.234 | 0.09619 | TRUE | FALSE |
| CHTOP | 0.198164665 | 0.0000644892 | 0.0578869659089368 | 0.722058504742872 | 1 | TRUE | FALSE | 1 | Hahn_only | -0.212 | 0.008251 | FALSE | TRUE |
| RCHY1 | 0.117148418 | 0.042309362 | 0.101256218449059 | 0.679939576466576 | 1 | TRUE | FALSE | 1 | Hahn_only | 0.002 | 0.9859 | TRUE | FALSE |
| ITGB4 | -0.066367549 | 0.651417406 | -0.540100618426681 | 0.0714654577068125 | -1 | FALSE | TRUE | 1 | Meyer_only | 0.635 | 0.02516 | FALSE | TRUE |
| GPATCH8 | -0.118046434 | 0.031731824 | -0.053654000721468 | 0.692265089109341 | -1 | TRUE | FALSE | 1 | Hahn_only | -0.042 | 0.3066 | TRUE | FALSE |
| FGD1 | 0.194412846 | 0.018110154 | 0.154259288120481 | 0.705898705457104 | 1 | TRUE | FALSE | 1 | Hahn_only | 0.189 | 0.005044 | TRUE | TRUE |
| OAS2 | 0.773176038 | 0.0000000363299 | 0.21358083865394 | 0.724590679734538 | 1 | TRUE | FALSE | 1 | Hahn_only | 1.144 | 0.00009544 | TRUE | TRUE |
| CD55 | -0.378571635 | 0.0000000327932 | -0.120466206670995 | 0.724866255300604 | -1 | TRUE | FALSE | 1 | Hahn_only | -0.316 | 0.01505 | TRUE | TRUE |
| FAM83F | -1.211993904 | 1.68066E-11 | -0.240767152821129 | 0.724868235517978 | -1 | TRUE | FALSE | 1 | Hahn_only | -0.416 | 0.1703 | TRUE | FALSE |
| NAP1L3 | 1.159641453 | 0.0000000158022 | 0.320422632727825 | 0.725339628819324 | 1 | TRUE | FALSE | 1 | Hahn_only | | | | FALSE |
| ARMC10 | 0.352357828 | 0.000000112013 | 0.0949332971826641 | 0.725339628819324 | 1 | TRUE | FALSE | 1 | Hahn_only | -0.004 | 0.9639 | FALSE | FALSE |
| HDHD2 | 0.267862718 | 0.001003344 | 0.11616812340746 | 0.724417051732057 | 1 | TRUE | FALSE | 1 | Hahn_only | 0.019 | 0.7261 | TRUE | FALSE |
| AC018647.1 | 0.713888376 | 0.000000292149 | 0.223031191097448 | 0.725432021890685 | 1 | TRUE | FALSE | 1 | Hahn_only | 0.863 | 0.0001663 | TRUE | TRUE |
| S1PR2 | -1.37746361 | 3.23958E-23 | -0.258900792455782 | 0.725528094280657 | -1 | TRUE | FALSE | 1 | Hahn_only | | | | FALSE |
| MADD | -0.771109373 | 4.92261E-21 | -0.0942008070421655 | 0.725755115751801 | -1 | TRUE | FALSE | 1 | Hahn_only | -0.234 | 0.002924 | TRUE | TRUE |
| EPC1 | -0.09617446 | 0.049173048 | -0.0830215140479514 | 0.676632799261691 | -1 | TRUE | FALSE | 1 | Hahn_only | 0.183 | 0.0003334 | FALSE | TRUE |
| SLC16A14 | 0.817628428 | 8.45599E-12 | 0.150348119037342 | 0.726228223303142 | 1 | TRUE | FALSE | 1 | Hahn_only | 0.985 | 0.00001182 | TRUE | TRUE |
| TENM4 | 1.183969392 | 0.000000173619 | 0.229962302525973 | 0.726228223303142 | 1 | TRUE | FALSE | 1 | Hahn_only | 1.214 | 0.00001784 | TRUE | TRUE |
| DLG2 | 0.482592715 | 0.000149793 | 0.104903525095636 | 0.726228223303142 | 1 | TRUE | FALSE | 1 | Hahn_only | 0.581 | 0.000131 | TRUE | TRUE |
| ANKRD33B | 0.418955206 | 0.026863575 | 0.435314895487245 | 0.699572578398901 | 1 | TRUE | FALSE | 1 | Hahn_only | 0.485 | 0.00761 | TRUE | TRUE |
| SYT7 | -0.306232456 | 0.009966006 | -0.158827043472873 | 0.716792941432429 | -1 | TRUE | FALSE | 1 | Hahn_only | -0.104 | 0.7095 | TRUE | FALSE |
| GXYLT1 | -0.125982184 | 0.036976636 | -0.0795915628563435 | 0.689932039552465 | -1 | TRUE | FALSE | 1 | Hahn_only | 0.1 | 0.1062 | FALSE | FALSE |
| ZFYVE28 | -0.312162035 | 0.001416429 | -0.161406687752525 | 0.725604629339431 | -1 | TRUE | FALSE | 1 | Hahn_only | -0.139 | 0.1739 | TRUE | FALSE |
| ABL2 | -0.451514932 | 3.08607E-12 | -0.0707099178129229 | 0.727045602065803 | -1 | TRUE | FALSE | 1 | Hahn_only | -0.016 | 0.827 | TRUE | FALSE |
| SP4 | -0.199053272 | 0.007405782 | -0.102100093903802 | 0.719667420250157 | -1 | TRUE | FALSE | 1 | Hahn_only | 0.151 | 0.05107 | FALSE | FALSE |
| AC138904.3 | 0.653605289 | 0.0000800183 | 0.121264242109661 | 0.727045602065803 | 1 | TRUE | FALSE | 1 | Hahn_only | | | | FALSE |
| RANP4 | 1.090947525 | 1.49577E-11 | 0.212874888290094 | 0.727143140662076 | 1 | TRUE | FALSE | 1 | Hahn_only | | | | FALSE |
| YBX1P10 | -0.168112995 | 0.027261445 | -0.114468845234149 | 0.700211012264561 | -1 | TRUE | FALSE | 1 | Hahn_only | | | | FALSE |
| YY1AP1 | -0.364965611 | 8.097E-20 | -0.053786352973685 | 0.728005575348343 | -1 | TRUE | FALSE | 1 | Hahn_only | -0.11 | 0.0388 | TRUE | TRUE |
| MPI | 0.530302335 | 0.00000000265826 | 0.0840543819040187 | 0.728359048901021 | 1 | TRUE | FALSE | 1 | Hahn_only | 0.303 | 0.005892 | TRUE | TRUE |
| HNRNPA2B1 | -0.082431041 | 0.0014014 | -0.0466080002538612 | 0.727045602065803 | -1 | TRUE | FALSE | 1 | Hahn_only | -0.253 | 0.00004815 | TRUE | TRUE |
| ACER3 | -0.505553951 | 9.39602E-20 | -0.109546072468715 | 0.728459575692087 | -1 | TRUE | FALSE | 1 | Hahn_only | -0.218 | 0.004057 | TRUE | TRUE |

| gene | hahn_logFC | hahn_padj | meyer_logFC | meyer_FDR | direction | sig_hahn | sig_meyer | n_sig_bulk | sig_source | sc_logFC_pseudobulk | sc_adjP_pseudobulk | sc_same_direction | sc_sig_adjP_lt0.05 |
|---|---|---|---|---|---|---|---|---|---|---|---|---|---|
| PDXDC1 | -0.364538148 | 1.62289E-16 | -0.0507004942586568 | 0.728685336150706 | -1 | TRUE | FALSE | 1 | Hahn_only | -0.09 | 0.1882 | TRUE | FALSE |
| CTBP2 | -0.187184805 | 0.000000024678 | -0.0641861248081312 | 0.729357880952443 | -1 | TRUE | FALSE | 1 | Hahn_only | -0.146 | 0.005044 | TRUE | TRUE |
| TCEA2 | 0.682024292 | 2.3139E-34 | 0.0927454195135601 | 0.7299216864264 | 1 | TRUE | FALSE | 1 | Hahn_only | 0.391 | 0.01709 | TRUE | TRUE |
| CLK4 | 0.488760047 | 0.000000260947 | 0.0994446043668007 | 0.7299216864264 | 1 | TRUE | FALSE | 1 | Hahn_only | 0.131 | 0.02528 | TRUE | TRUE |
| GLA | -0.234618045 | 0.000491438 | -0.243145557606762 | 0.72968257868677 | -1 | TRUE | FALSE | 1 | Hahn_only | -0.072 | 0.824 | TRUE | FALSE |
| RIF1 | -0.380665764 | 0.000000345617 | -0.0517707359723379 | 0.730507508404488 | -1 | TRUE | FALSE | 1 | Hahn_only | -0.114 | 0.05906 | TRUE | FALSE |
| SAMD5 | 0.957048816 | 6.56931E-10 | 0.255196630321598 | 0.730655496943525 | 1 | TRUE | FALSE | 1 | Hahn_only | 1.141 | 0.0000109 | TRUE | TRUE |
| FAM169A | 0.075858661 | 0.64430457 | 0.491411867924896 | 0.0868390728875223 | 1 | FALSE | TRUE | 1 | Meyer_only | 0.422 | 0.04519 | TRUE | TRUE |
| TOMM40 | -0.191266923 | 0.001706286 | -0.0983547556315373 | 0.72968257868677 | -1 | TRUE | FALSE | 1 | Hahn_only | -0.523 | 0.0000008372 | TRUE | TRUE |
| RFLNB | -0.366652754 | 0.001940331 | -0.150742859308277 | 0.7299216864264 | -1 | TRUE | FALSE | 1 | Hahn_only | 0.175 | 0.4173 | FALSE | FALSE |
| HIVEP3 | -0.501714599 | 0.00000000220958 | -0.15286110734474 | 0.731870993260184 | -1 | TRUE | FALSE | 1 | Hahn_only | -0.21 | 0.05443 | TRUE | FALSE |
| DUS2 | 0.385662841 | 0.00000000965473 | 0.151863855692257 | 0.731870993260184 | 1 | TRUE | FALSE | 1 | Hahn_only | 0.16 | 0.02153 | TRUE | TRUE |
| RAB3IL1 | -0.283455152 | 0.002491002 | -0.164840791605795 | 0.729476546178997 | -1 | TRUE | FALSE | 1 | Hahn_only | -0.127 | 0.5636 | TRUE | FALSE |
| DPH1 | 0.423845148 | 0.00000000260137 | 0.143185766764828 | 0.732132314903973 | 1 | TRUE | FALSE | 1 | Hahn_only | 0.095 | 0.6085 | TRUE | FALSE |
| TSPAN32 | 1.291149306 | 1.07408E-23 | 0.121865587802924 | 0.732182749694262 | 1 | TRUE | FALSE | 1 | Hahn_only | 0.86 | 0.001253 | TRUE | TRUE |
| FAM160B2 | 0.244718484 | 0.00000000955043 | 0.064829514557715 | 0.732182749694262 | 1 | TRUE | FALSE | 1 | Hahn_only | -0.11 | 0.1306 | FALSE | FALSE |
| EIF3M | -0.19106586 | 0.000000097109 | -0.0620907436122751 | 0.732182749694262 | -1 | TRUE | FALSE | 1 | Hahn_only | -0.214 | 0.001269 | TRUE | TRUE |
| CCDC85A | -0.521945146 | 0.0000639181 | -0.112419043459113 | 0.732132314903973 | -1 | TRUE | FALSE | 1 | Hahn_only | 0.159 | 0.5326 | FALSE | FALSE |
| PITPNA-AS1 | 0.387255914 | 0.00000940802 | 0.188075227043359 | 0.732259986181888 | 1 | TRUE | FALSE | 1 | Hahn_only | | | | FALSE |
| PTAFR | -0.845165145 | 0.0000980658 | -0.295962273465047 | 0.732259986181888 | -1 | TRUE | FALSE | 1 | Hahn_only | 0.001 | 0.9946 | FALSE | FALSE |
| AC007114.1 | 0.522790609 | 0.000264658 | 0.271345638237245 | 0.732132314903973 | 1 | TRUE | FALSE | 1 | Hahn_only | 0.358 | 0.07133 | TRUE | FALSE |
| STON1 | -0.339364882 | 0.000409565 | -0.16654933540181 | 0.732132314903973 | -1 | TRUE | FALSE | 1 | Hahn_only | | | | FALSE |
| VAT1 | -0.278648219 | 0.000396368 | -0.0983284397161155 | 0.732182749694262 | -1 | TRUE | FALSE | 1 | Hahn_only | 0.022 | 0.9477 | FALSE | FALSE |
| C19orf18 | 0.75218715 | 0.00000196382 | 0.150667952755819 | 0.732616107363116 | 1 | TRUE | FALSE | 1 | Hahn_only | 0.101 | 0.5256 | TRUE | FALSE |
| ZNF532 | -0.210772205 | 0.00000494964 | -0.0616497484522373 | 0.732616107363116 | -1 | TRUE | FALSE | 1 | Hahn_only | 0.161 | 0.01078 | FALSE | TRUE |
| METTL18 | 0.194899492 | 0.042506976 | 0.386665690424276 | 0.690114691060708 | 1 | TRUE | FALSE | 1 | Hahn_only | | | | FALSE |
| GTPBP3 | 0.264143323 | 0.0000295166 | 0.159619933083033 | 0.732616107363116 | 1 | TRUE | FALSE | 1 | Hahn_only | 0.128 | 0.3587 | TRUE | FALSE |
| ARHGDIG | 0.688218925 | 0.002497916 | 0.300703299145456 | 0.730253598992782 | 1 | TRUE | FALSE | 1 | Hahn_only | | | | FALSE |
| AL592424.1 | 0.405401986 | 0.001239339 | 0.354322862026741 | 0.731548587934068 | 1 | TRUE | FALSE | 1 | Hahn_only | | | | FALSE |
| ANXA2 | -0.849898571 | 1.40339E-20 | -0.145600920528672 | 0.732816915274073 | -1 | TRUE | FALSE | 1 | Hahn_only | -0.226 | 0.1417 | TRUE | FALSE |
| C11orf1 | 0.275612079 | 0.00020244 | 0.152625987335039 | 0.732616107363116 | 1 | TRUE | FALSE | 1 | Hahn_only | 0.641 | 0.008516 | TRUE | TRUE |
| SLC25A36 | -0.195656608 | 0.016863411 | -0.0627791392998028 | 0.71630779218873 | -1 | TRUE | FALSE | 1 | Hahn_only | -0.03 | 0.8726 | TRUE | FALSE |
| TBCCD1 | -0.170920769 | 0.001794925 | -0.134337971197262 | 0.731548587934068 | -1 | TRUE | FALSE | 1 | Hahn_only | 0.086 | 0.1832 | FALSE | FALSE |
| KIAA0753 | 0.199564677 | 0.001488376 | 0.0867149443516486 | 0.732182749694262 | 1 | TRUE | FALSE | 1 | Hahn_only | 0.195 | 0.002095 | TRUE | TRUE |
| ZER1 | -0.130988646 | 0.006642345 | -0.067280962189274 | 0.727291384971484 | -1 | TRUE | FALSE | 1 | Hahn_only | -0.128 | 0.05081 | TRUE | FALSE |
| MFF | -0.130427134 | 0.00010645 | -0.0576920517136629 | 0.734124095454405 | -1 | TRUE | FALSE | 1 | Hahn_only | 0.031 | 0.5701 | FALSE | FALSE |
| ZNF592 | -0.352427705 | 5.918E-17 | -0.0963926384019895 | 0.73423456796992 | -1 | TRUE | FALSE | 1 | Hahn_only | -0.124 | 0.02124 | TRUE | TRUE |
| ANKRD11 | -0.424016418 | 5.39911E-14 | -0.0487807838509803 | 0.73423456796992 | -1 | TRUE | FALSE | 1 | Hahn_only | -0.269 | 0.00000653 | TRUE | TRUE |
| YPEL2 | 0.310603751 | 0.000122681 | 0.0865467216126472 | 0.734124095454405 | 1 | TRUE | FALSE | 1 | Hahn_only | 0.136 | 0.1716 | TRUE | FALSE |
| POLR2L | 0.235403884 | 0.000180009 | 0.0882265721027433 | 0.734437857698065 | 1 | TRUE | FALSE | 1 | Hahn_only | | | | FALSE |
| TBC1D8B | -0.371054248 | 0.000672808 | -0.177868085755426 | 0.73423456796992 | -1 | TRUE | FALSE | 1 | Hahn_only | 0.575 | 0.002665 | FALSE | TRUE |
| AC036108.3 | -0.357146641 | 0.010013989 | -0.209223578824905 | 0.725095569308166 | -1 | TRUE | FALSE | 1 | Hahn_only | -0.272 | 0.1213 | TRUE | FALSE |
| ANXA2P2 | -0.828901077 | 1.01465E-16 | -0.329937880547631 | 0.735181249896717 | -1 | TRUE | FALSE | 1 | Hahn_only | | | | FALSE |
| PRRC2B | -0.202010902 | 0.00079113 | -0.0491225112054909 | 0.735889697000064 | -1 | TRUE | FALSE | 1 | Hahn_only | -0.079 | 0.07693 | TRUE | FALSE |
| FAM78B | -0.766849544 | 4.33874E-14 | -0.192669678976579 | 0.736996761729494 | -1 | TRUE | FALSE | 1 | Hahn_only | -0.068 | 0.5991 | TRUE | FALSE |
| TGFBR2 | -0.606170682 | 8.35561E-22 | -0.0749599690923575 | 0.737218420509246 | -1 | TRUE | FALSE | 1 | Hahn_only | -0.376 | 0.0001796 | TRUE | TRUE |
| SLC25A11 | 0.251360706 | 0.0000625703 | 0.0792546337900923 | 0.737218420509246 | 1 | TRUE | FALSE | 1 | Hahn_only | -0.132 | 0.6872 | FALSE | FALSE |
| SLC22A18 | 0.814733957 | 0.000000284362 | 0.164403776103988 | 0.738158498864324 | 1 | TRUE | FALSE | 1 | Hahn_only | 0.199 | 0.5033 | TRUE | FALSE |
| ZCCHC4 | 0.250794118 | 0.000000293098 | 0.0946228491350943 | 0.738158498864324 | 1 | TRUE | FALSE | 1 | Hahn_only | 0.098 | 0.2088 | TRUE | FALSE |
| HMGN1 | 0.814143862 | 2.17426E-26 | 0.0864743489887785 | 0.738539821275154 | 1 | TRUE | FALSE | 1 | Hahn_only | 0.638 | 0.000005759 | TRUE | TRUE |
| MRPS14 | 0.139608284 | 0.000284789 | 0.0890115865801074 | 0.738262149891292 | 1 | TRUE | FALSE | 1 | Hahn_only | -0.14 | 0.06956 | FALSE | FALSE |
| TMEM39B | 0.300023747 | 0.0000117568 | 0.154935822242617 | 0.738539821275154 | 1 | TRUE | FALSE | 1 | Hahn_only | 0.171 | 0.05108 | TRUE | FALSE |
| HS3ST3B1 | -0.824505478 | 0.00000118186 | -0.2477282748529 | 0.738734356534539 | -1 | TRUE | FALSE | 1 | Hahn_only | -0.127 | 0.4957 | TRUE | FALSE |
| EPSTI1 | 0.667549719 | 0.0000592532 | 0.218532250587877 | 0.738734356534539 | 1 | TRUE | FALSE | 1 | Hahn_only | 1.085 | 0.000003916 | TRUE | TRUE |
| MSRB2 | 0.33595016 | 0.00000000197581 | 0.0770733712526225 | 0.738833326845641 | 1 | TRUE | FALSE | 1 | Hahn_only | 0.164 | 0.09795 | TRUE | FALSE |
| CCDC106 | 0.204323724 | 0.001148807 | 0.127296390245769 | 0.737695441435964 | 1 | TRUE | FALSE | 1 | Hahn_only | -0.152 | 0.5742 | FALSE | FALSE |

| gene | hahn_logFC | hahn_padj | meyer_logFC | meyer_FDR | direction | sig_hahn | sig_meyer | n_sig_bulk | sig_source | sc_logFC_pseudobulk | sc_adjP_pseudobulk | sc_same_direction | sc_sig_adjP_lt0.05 |
|---|---|---|---|---|---|---|---|---|---|---|---|---|---|
| BRWD3 | -0.250395543 | 0.002091708 | -0.070372281781782 | 0.737963824298848 | -1 | TRUE | FALSE | 1 | Hahn_only | -0.012 | 0.8345 | TRUE | FALSE |
| C7orf50 | 0.512269916 | 1.63928E-12 | 0.0919211399361616 | 0.74018767030656 | 1 | TRUE | FALSE | 1 | Hahn_only | 0.217 | 0.0004123 | TRUE | TRUE |
| REEP4 | 0.444871511 | 0.000000221346 | 0.165136270442068 | 0.740261830145278 | 1 | TRUE | FALSE | 1 | Hahn_only | -0.216 | 0.3254 | FALSE | FALSE |
| RWDD4P2 | -0.303990836 | 0.000000779287 | -0.325206006677498 | 0.740541634022613 | -1 | TRUE | FALSE | 1 | Hahn_only | | | | FALSE |
| COMTD1 | -0.284168147 | 0.016190273 | -0.151464975944218 | 0.724417051732057 | -1 | TRUE | FALSE | 1 | Hahn_only | -0.95 | 0.00001091 | TRUE | TRUE |
| DUS4L | 0.226009725 | 0.0000837611 | 0.111699392816585 | 0.740600399177458 | 1 | TRUE | FALSE | 1 | Hahn_only | 0.028 | 0.792 | TRUE | FALSE |
| NAMPTP1 | -1.133625516 | 1.68678E-18 | -0.362605203186585 | 0.741406435996591 | -1 | TRUE | FALSE | 1 | Hahn_only | | | | FALSE |
| FZD1 | 0.387245944 | 0.004300489 | 0.140837623093834 | 0.737109827236048 | 1 | TRUE | FALSE | 1 | Hahn_only | | | | FALSE |
| C1QTNF2 | 1.146478872 | 2.85891E-18 | 0.323307329475433 | 0.74185948059565 | 1 | TRUE | FALSE | 1 | Hahn_only | 1.308 | 0.00000004042 | TRUE | TRUE |
| GNPDA2 | -0.413421292 | 0.00000000607099 | -0.0915574782308327 | 0.741892054382948 | -1 | TRUE | FALSE | 1 | Hahn_only | -0.054 | 0.4541 | TRUE | FALSE |
| AGO4 | 0.096139302 | 0.036966084 | 0.0598479972736357 | 0.70506560286663 | 1 | TRUE | FALSE | 1 | Hahn_only | 0.056 | 0.3935 | TRUE | FALSE |
| AIG1 | 0.245945142 | 0.00030971 | 0.0879213007663429 | 0.741892054382948 | 1 | TRUE | FALSE | 1 | Hahn_only | 0.367 | 0.04015 | TRUE | TRUE |
| XRN2 | -0.316868538 | 9.15016E-19 | -0.0481299953427655 | 0.742214022047481 | -1 | TRUE | FALSE | 1 | Hahn_only | -0.224 | 0.0001947 | TRUE | TRUE |
| SLC9A5 | 0.392837445 | 0.021111662 | 0.219218477249871 | 0.721648001270937 | 1 | TRUE | FALSE | 1 | Hahn_only | 0.179 | 0.06927 | TRUE | FALSE |
| CCNC | -0.237931143 | 0.00000177668 | -0.0752885750508956 | 0.74297550710387 | -1 | TRUE | FALSE | 1 | Hahn_only | -0.023 | 0.6332 | TRUE | FALSE |
| MT-ND2 | -0.262573109 | 0.004151813 | -0.208442249762933 | 0.738833326845641 | -1 | TRUE | FALSE | 1 | Hahn_only | | | | FALSE |
| SAMD4B | -0.189863438 | 0.00014494 | -0.0751491900455774 | 0.743014185030494 | -1 | TRUE | FALSE | 1 | Hahn_only | 0.06 | 0.2745 | FALSE | FALSE |
| TMPO | -0.309176041 | 1.04395E-10 | -0.0795574121118248 | 0.743398745637937 | -1 | TRUE | FALSE | 1 | Hahn_only | 0.225 | 0.08405 | FALSE | FALSE |
| SLC25A4 | -0.179799435 | 0.00016137 | -0.076132548809865 | 0.743502247998089 | -1 | TRUE | FALSE | 1 | Hahn_only | -0.602 | 0.001937 | TRUE | TRUE |
| EXTL1 | 0.670748947 | 0.014280946 | 0.296871692424426 | 0.7299216864264 | 1 | TRUE | FALSE | 1 | Hahn_only | -0.087 | 0.7857 | FALSE | FALSE |
| AP5B1 | -0.599787278 | 1.69901E-19 | -0.117034126071765 | 0.74484744381945 | -1 | TRUE | FALSE | 1 | Hahn_only | -0.301 | 0.0145 | TRUE | TRUE |
| ZNF436-AS1 | 1.25593884 | 4.6371E-18 | 0.247001705925916 | 0.74484744381945 | 1 | TRUE | FALSE | 1 | Hahn_only | 0.363 | 0.06579 | TRUE | FALSE |
| NCOA1 | -0.41905703 | 5.04689E-14 | -0.0543076148986713 | 0.74484744381945 | -1 | TRUE | FALSE | 1 | Hahn_only | 0.033 | 0.6167 | FALSE | FALSE |
| PLPP3 | -0.770649557 | 6.83084E-14 | -0.117989192375782 | 0.74484744381945 | -1 | TRUE | FALSE | 1 | Hahn_only | -0.777 | 0.000000006232 | TRUE | TRUE |
| WDR48 | 0.225671284 | 0.000000317366 | 0.0718457286009462 | 0.74484744381945 | 1 | TRUE | FALSE | 1 | Hahn_only | 0.083 | 0.2357 | TRUE | FALSE |
| FASN | -0.865631865 | 2.64822E-15 | -0.137070370270739 | 0.745175327375525 | -1 | TRUE | FALSE | 1 | Hahn_only | -1.979 | 0.0001399 | TRUE | TRUE |
| CNPY4 | 0.466719394 | 6.08536E-15 | 0.138924828444301 | 0.745552482728081 | 1 | TRUE | FALSE | 1 | Hahn_only | 0.299 | 0.02495 | TRUE | TRUE |
| GLUL | -1.410121611 | 3.25589E-55 | -0.112447983389507 | 0.74565493631242 | -1 | TRUE | FALSE | 1 | Hahn_only | -2.872 | 3.523E-10 | TRUE | TRUE |
| ANKRD34C | 1.401472316 | 0.000000490741 | 0.597646878956717 | 0.74565493631242 | 1 | TRUE | FALSE | 1 | Hahn_only | | | | FALSE |
| URGCP | 0.12860339 | 0.003460855 | 0.0683771238037804 | 0.742707156820247 | 1 | TRUE | FALSE | 1 | Hahn_only | 0.209 | 0.0003248 | TRUE | TRUE |
| PSMA3 | -0.157399766 | 0.000625695 | -0.06317320807721 | 0.745552482728081 | -1 | TRUE | FALSE | 1 | Hahn_only | -0.026 | 0.5941 | TRUE | FALSE |
| CISD3 | -0.21465372 | 0.000399015 | -0.0900298496804582 | 0.745981018428535 | -1 | TRUE | FALSE | 1 | Hahn_only | -0.264 | 0.1057 | TRUE | FALSE |
| CASKIN2 | -0.260693887 | 0.0000830727 | -0.0849717691798507 | 0.746383038135876 | -1 | TRUE | FALSE | 1 | Hahn_only | -0.122 | 0.5157 | TRUE | FALSE |
| SNAPC3 | 0.227236966 | 0.000098028 | 0.0676098179132811 | 0.746383038135876 | 1 | TRUE | FALSE | 1 | Hahn_only | 0.163 | 0.001075 | TRUE | TRUE |
| ACVRL1 | -0.771265259 | 1.0823E-19 | -0.0852404380507469 | 0.746664606442793 | -1 | TRUE | FALSE | 1 | Hahn_only | -0.376 | 0.02021 | TRUE | TRUE |
| IFT43 | 0.419713638 | 0.00000000886646 | 0.15074495060475 | 0.746664606442793 | 1 | TRUE | FALSE | 1 | Hahn_only | 0.054 | 0.5538 | TRUE | FALSE |
| GTF3C2 | -0.249021859 | 4.7339E-20 | -0.0741278648740498 | 0.746907571483478 | -1 | TRUE | FALSE | 1 | Hahn_only | -0.085 | 0.08128 | TRUE | FALSE |
| RNF169 | -0.303239964 | 0.0000000168348 | -0.0537291148065729 | 0.746907571483478 | -1 | TRUE | FALSE | 1 | Hahn_only | -0.091 | 0.3246 | TRUE | FALSE |
| USP1 | -0.215523961 | 0.000000723031 | -0.0828091477421563 | 0.746907571483478 | -1 | TRUE | FALSE | 1 | Hahn_only | 0.013 | 0.9053 | FALSE | FALSE |
| TET3 | -0.305924796 | 0.000985194 | -0.121573185539138 | 0.745993972112038 | -1 | TRUE | FALSE | 1 | Hahn_only | -0.256 | 0.02957 | TRUE | TRUE |
| CDC42BPA | -0.235521077 | 0.00012016 | -0.0608094366024241 | 0.746907571483478 | -1 | TRUE | FALSE | 1 | Hahn_only | 0.231 | 0.000132 | FALSE | TRUE |
| RAF1 | -0.319659938 | 1.99855E-11 | -0.050899371804126 | 0.747610670065029 | -1 | TRUE | FALSE | 1 | Hahn_only | -0.167 | 0.01029 | TRUE | TRUE |
| KCNJ12 | -0.28323367 | 0.000949881 | -0.110994996808245 | 0.746664606442793 | -1 | TRUE | FALSE | 1 | Hahn_only | 0.218 | 0.2527 | FALSE | FALSE |
| PPL | -1.246344162 | 1.98833E-20 | -0.183503890414332 | 0.747781903125854 | -1 | TRUE | FALSE | 1 | Hahn_only | -0.65 | 0.0001308 | TRUE | TRUE |
| PAAF1 | 0.595785543 | 7.07593E-15 | 0.0965082800243484 | 0.747781903125854 | 1 | TRUE | FALSE | 1 | Hahn_only | 0.278 | 0.002071 | TRUE | TRUE |
| SNRNP200 | -0.27360095 | 0.00000000119631 | -0.0421097808859463 | 0.747781903125854 | -1 | TRUE | FALSE | 1 | Hahn_only | -0.019 | 0.7578 | TRUE | FALSE |
| EGR1 | -1.369151051 | 0.000000336142 | -0.4911395452752 | 0.747781903125854 | -1 | TRUE | FALSE | 1 | Hahn_only | -0.491 | 0.3889 | TRUE | FALSE |
| ENTPD3-AS1 | 0.473414277 | 0.000105894 | 0.214827649895814 | 0.747781903125854 | 1 | TRUE | FALSE | 1 | Hahn_only | 0.47 | 0.0001212 | TRUE | TRUE |
| FOS | -3.077944596 | 3.0019E-19 | -0.850056969119546 | 0.74790133940404 | -1 | TRUE | FALSE | 1 | Hahn_only | -0.146 | 0.8577 | TRUE | FALSE |
| FOXN3 | -0.691415408 | 5.16879E-25 | -0.0697542301286311 | 0.74790133940404 | -1 | TRUE | FALSE | 1 | Hahn_only | 0.092 | 0.3291 | FALSE | FALSE |
| GMPS | -0.307427599 | 8.17306E-20 | -0.0607442917678013 | 0.74790133940404 | -1 | TRUE | FALSE | 1 | Hahn_only | -0.108 | 0.1116 | TRUE | FALSE |
| TMEM182 | 0.524935156 | 4.24456E-14 | 0.0970196819724952 | 0.74790133940404 | 1 | TRUE | FALSE | 1 | Hahn_only | 0.162 | 0.46 | TRUE | FALSE |
| ATP6AP1L | 0.846040478 | 2.86289E-10 | 0.163195799214018 | 0.74790133940404 | 1 | TRUE | FALSE | 1 | Hahn_only | 0.246 | 0.1594 | TRUE | FALSE |
| RHEB | -0.32478303 | 0.00000000462922 | -0.058858080663261 | 0.74790133940404 | -1 | TRUE | FALSE | 1 | Hahn_only | -0.649 | 0.0000003089 | TRUE | TRUE |
| SLC43A3 | -0.514976371 | 0.0000000365813 | -0.170559824458326 | 0.74790133940404 | -1 | TRUE | FALSE | 1 | Hahn_only | -0.615 | 0.001037 | TRUE | TRUE |
| POP5 | 0.363832947 | 0.00000100365 | 0.112790654945567 | 0.748406835507056 | 1 | TRUE | FALSE | 1 | Hahn_only | 0.429 | 0.007011 | TRUE | TRUE |

| gene | hahn_logFC | hahn_padj | meyer_logFC | meyer_FDR | direction | sig_hahn | sig_meyer | n_sig_bulk | sig_source | sc_logFC_pseudobulk | sc_adjP_pseudobulk | sc_same_direction | sc_sig_adjP_lt0.05 |
|---|---|---|---|---|---|---|---|---|---|---|---|---|---|
| C2orf88 | -0.598250167 | 1.14437E-12 | -0.0950652751384445 | 0.748960441550885 | -1 | TRUE | FALSE | 1 | Hahn_only | 0.054 | 0.5815 | FALSE | FALSE |
| FLAD1 | -0.123094758 | 0.016435326 | -0.0829158669813919 | 0.732616107363116 | -1 | TRUE | FALSE | 1 | Hahn_only | -0.224 | 0.005802 | TRUE | TRUE |
| PLXDC1 | 0.982312571 | 2.00552E-13 | 0.145470481307042 | 0.749210710995966 | 1 | TRUE | FALSE | 1 | Hahn_only | 0.446 | 0.02888 | TRUE | TRUE |
| ADAT2 | 0.38362503 | 0.000851464 | 0.16475252444469 | 0.748406835507056 | 1 | TRUE | FALSE | 1 | Hahn_only | 0.014 | 0.9171 | TRUE | FALSE |
| PEX12 | 0.436913293 | 7.80059E-15 | 0.153750177258805 | 0.749693761396083 | 1 | TRUE | FALSE | 1 | Hahn_only | | | | FALSE |
| TRMT61A | -0.247347582 | 0.000131669 | -0.187525834304508 | 0.749917478385983 | -1 | TRUE | FALSE | 1 | Hahn_only | -0.218 | 0.3922 | TRUE | FALSE |
| DMAC2 | 0.169265791 | 0.005256673 | 0.0666204344587409 | 0.74484744381945 | 1 | TRUE | FALSE | 1 | Hahn_only | 0.325 | 0.00963 | TRUE | TRUE |
| AZGP1 | -0.354023612 | 0.043515847 | -0.336977374810444 | 0.706728585358116 | -1 | TRUE | FALSE | 1 | Hahn_only | -0.882 | 0.002083 | TRUE | TRUE |
| MAPK10 | 0.97284144 | 9.02936E-12 | 0.175031177971254 | 0.750292994622629 | 1 | TRUE | FALSE | 1 | Hahn_only | 0.616 | 0.0006224 | TRUE | TRUE |
| EVL | 0.50568028 | 6.91037E-11 | 0.0610595698625736 | 0.750292994622629 | 1 | TRUE | FALSE | 1 | Hahn_only | 0.333 | 0.00001054 | TRUE | TRUE |
| EPHA2 | -0.209722141 | 0.040919249 | -0.171389259461559 | 0.70953057384817 | -1 | TRUE | FALSE | 1 | Hahn_only | 0.064 | 0.7398 | FALSE | FALSE |
| ZNF593 | -0.199583213 | 0.048981186 | -0.16845407886499 | 0.701636188252304 | -1 | TRUE | FALSE | 1 | Hahn_only | | | | FALSE |
| TFPI | -0.987096169 | 1.78038E-20 | -0.117616215508571 | 0.750744393730887 | -1 | TRUE | FALSE | 1 | Hahn_only | -0.461 | 0.01364 | TRUE | TRUE |
| C1orf167 | 0.621634559 | 0.003112629 | 0.367021638412303 | 0.747781903125854 | 1 | TRUE | FALSE | 1 | Hahn_only | -0.005 | 0.98 | FALSE | FALSE |
| IVD | 0.480973349 | 3.33295E-15 | 0.0735915261470529 | 0.751152452003014 | 1 | TRUE | FALSE | 1 | Hahn_only | 0.023 | 0.7897 | TRUE | FALSE |
| GNAQ | -0.328385064 | 0.000010739 | -0.0753214623484241 | 0.751152452003014 | -1 | TRUE | FALSE | 1 | Hahn_only | 0.126 | 0.3613 | FALSE | FALSE |
| VPS37C | -0.223650335 | 0.000077051 | -0.100937232292299 | 0.75117954376375 | -1 | TRUE | FALSE | 1 | Hahn_only | -0.064 | 0.4536 | TRUE | FALSE |
| STK24 | -0.163105137 | 0.0000304381 | -0.0479302008723908 | 0.751486702712324 | -1 | TRUE | FALSE | 1 | Hahn_only | -0.068 | 0.1641 | TRUE | FALSE |
| MYH6 | -3.617526 | 8.36796E-35 | -0.396982835238736 | 0.751852114573913 | -1 | TRUE | FALSE | 1 | Hahn_only | -2.709 | 0.00000004458 | TRUE | TRUE |
| ADRM1 | -0.282466369 | 0.0000000537071 | -0.0597138087602739 | 0.751852114573913 | -1 | TRUE | FALSE | 1 | Hahn_only | -0.726 | 0.04885 | TRUE | TRUE |
| TIPRL | 0.192991993 | 0.001153862 | 0.0676360821788325 | 0.750909861600958 | 1 | TRUE | FALSE | 1 | Hahn_only | 0.148 | 0.03962 | TRUE | TRUE |
| IFIT2 | 1.350763559 | 1.07408E-23 | 0.172426708898253 | 0.75206910669183 | 1 | TRUE | FALSE | 1 | Hahn_only | -0.082 | 0.5689 | FALSE | FALSE |
| KANSL1 | -0.177496518 | 0.000980104 | -0.102273458247866 | 0.751152452003014 | -1 | TRUE | FALSE | 1 | Hahn_only | -0.401 | 0.0007776 | TRUE | TRUE |
| HNRNPD | 0.071711277 | 0.0179016 | 0.0424994451030767 | 0.734437857698065 | 1 | TRUE | FALSE | 1 | Hahn_only | -0.07 | 0.1368 | FALSE | FALSE |
| COL5A3 | -0.420161916 | 0.000283631 | -0.130534019251868 | 0.75206910669183 | -1 | TRUE | FALSE | 1 | Hahn_only | -0.862 | 0.00000008759 | TRUE | TRUE |
| CHIC2 | -0.437132653 | 0.0000000866838 | -0.0833751550455611 | 0.75255849483028 | -1 | TRUE | FALSE | 1 | Hahn_only | -0.323 | 0.0007247 | TRUE | TRUE |
| CXorf56 | 0.246192283 | 0.001027462 | 0.0916175633493999 | 0.751852114573913 | 1 | TRUE | FALSE | 1 | Hahn_only | -0.044 | 0.5601 | FALSE | FALSE |
| AKAP8 | -0.531129134 | 1.10781E-23 | -0.0587824996320424 | 0.752885209125514 | -1 | TRUE | FALSE | 1 | Hahn_only | -0.161 | 0.0002544 | TRUE | TRUE |
| DAAM2 | -0.832155276 | 2.45291E-22 | -0.113434880859111 | 0.752885209125514 | -1 | TRUE | FALSE | 1 | Hahn_only | -0.628 | 0.000001414 | TRUE | TRUE |
| PPM1D | -0.583487706 | 7.54981E-23 | -0.113951792849069 | 0.752885209125514 | -1 | TRUE | FALSE | 1 | Hahn_only | -0.256 | 0.00003343 | TRUE | TRUE |
| ITGAX | 1.920359206 | 2.58698E-14 | 0.334169726611663 | 0.752885209125514 | 1 | TRUE | FALSE | 1 | Hahn_only | 0.348 | 0.3455 | TRUE | FALSE |
| HADHA | -0.565347146 | 9.44992E-12 | -0.105586161841525 | 0.752885209125514 | -1 | TRUE | FALSE | 1 | Hahn_only | -0.859 | 0.00001351 | TRUE | TRUE |
| PIK3R4 | -0.320100299 | 1.0011E-11 | -0.0580309297876173 | 0.752885209125514 | -1 | TRUE | FALSE | 1 | Hahn_only | -0.054 | 0.311 | TRUE | FALSE |
| CLCN2 | 0.501342446 | 0.000011291 | 0.282626735896677 | 0.752985941248439 | 1 | TRUE | FALSE | 1 | Hahn_only | 0.047 | 0.7127 | TRUE | FALSE |
| ZNF57 | -0.508613825 | 0.0000265796 | -0.210741536182086 | 0.752985941248439 | -1 | TRUE | FALSE | 1 | Hahn_only | -0.251 | 0.05815 | TRUE | FALSE |
| JADE1 | -0.707980039 | 1.3037E-38 | -0.0676439377532468 | 0.753017767366052 | -1 | TRUE | FALSE | 1 | Hahn_only | -0.992 | 2.552E-10 | TRUE | TRUE |
| TACC1 | -0.796209647 | 5.41471E-20 | -0.102898560877861 | 0.75326165599781 | -1 | TRUE | FALSE | 1 | Hahn_only | -0.869 | 0.0000001692 | TRUE | TRUE |
| RWDD1 | -0.439460256 | 1.73043E-15 | -0.0745975713063175 | 0.753280731260066 | -1 | TRUE | FALSE | 1 | Hahn_only | -0.321 | 0.00004018 | TRUE | TRUE |
| MARK2 | -0.28596515 | 0.0000000948888 | -0.051947233918937 | 0.753280731260066 | -1 | TRUE | FALSE | 1 | Hahn_only | -0.062 | 0.1387 | TRUE | FALSE |
| JOSD1 | -0.443799959 | 3.07314E-13 | -0.0986420231851924 | 0.753308267081412 | -1 | TRUE | FALSE | 1 | Hahn_only | -0.109 | 0.3613 | TRUE | FALSE |
| AP3S2 | -0.128809442 | 0.00682632 | -0.0774423431678098 | 0.746664606442793 | -1 | TRUE | FALSE | 1 | Hahn_only | -0.23 | 0.0001473 | TRUE | TRUE |
| USP2 | -0.496783957 | 2.15993E-11 | -0.0816500875473167 | 0.754002372453889 | -1 | TRUE | FALSE | 1 | Hahn_only | -0.237 | 0.246 | TRUE | FALSE |
| B4GALT3 | -0.217648725 | 0.000376141 | -0.102200745521216 | 0.753831658328272 | -1 | TRUE | FALSE | 1 | Hahn_only | -0.26 | 0.03087 | TRUE | TRUE |
| TNFRSF10D | -0.332147571 | 0.007057101 | -0.273638289251529 | 0.74790133940404 | -1 | TRUE | FALSE | 1 | Hahn_only | 0.206 | 0.3373 | FALSE | FALSE |
| RPL18A | -0.194343341 | 0.002000695 | -0.0737598858125441 | 0.753308267081412 | -1 | TRUE | FALSE | 1 | Hahn_only | | | | FALSE |
| PFDN2 | 0.12741597 | 0.028461792 | 0.0768340013738061 | 0.727045602065803 | 1 | TRUE | FALSE | 1 | Hahn_only | -0.352 | 0.0001932 | FALSE | TRUE |
| PRKCD | -0.373191738 | 0.000718912 | -0.171910853582925 | 0.754865911650459 | -1 | TRUE | FALSE | 1 | Hahn_only | -0.299 | 0.05526 | TRUE | FALSE |
| AL139398.1 | 0.775818118 | 0.000000490948 | 0.241957416352701 | 0.755690369351709 | 1 | TRUE | FALSE | 1 | Hahn_only | 0.17 | 0.5772 | TRUE | FALSE |
| MAPRE3 | 0.188557954 | 0.001338047 | 0.103057031720493 | 0.754449954078936 | 1 | TRUE | FALSE | 1 | Hahn_only | -0.156 | 0.03595 | FALSE | TRUE |
| NSDHL | -0.649944358 | 1.91836E-13 | -0.137744162416145 | 0.756148790237438 | -1 | TRUE | FALSE | 1 | Hahn_only | -0.481 | 0.001091 | TRUE | TRUE |
| TXNRD3 | -0.251294881 | 0.003630035 | -0.104772974802885 | 0.75255849483028 | -1 | TRUE | FALSE | 1 | Hahn_only | 0.089 | 0.3842 | FALSE | FALSE |
| DPP7 | -0.151176824 | 0.016096499 | -0.0709334308930731 | 0.74018767030656 | -1 | TRUE | FALSE | 1 | Hahn_only | -0.714 | 0.000007635 | TRUE | TRUE |
| P2RY14 | -0.420753331 | 0.001019755 | -0.188353738435014 | 0.755647595776454 | -1 | TRUE | FALSE | 1 | Hahn_only | -0.02 | 0.9303 | TRUE | FALSE |
| NAGA | -0.392825174 | 2.02687E-12 | -0.150584032169495 | 0.756677937867391 | -1 | TRUE | FALSE | 1 | Hahn_only | -0.326 | 0.1999 | TRUE | FALSE |
| KCTD6 | 0.157570817 | 0.006987849 | 0.133223670440737 | 0.749917478385983 | 1 | TRUE | FALSE | 1 | Hahn_only | 0.052 | 0.6286 | TRUE | FALSE |
| LAMA4 | 0.721370189 | 2.47019E-17 | 0.081577034821325 | 0.757089162472205 | 1 | TRUE | FALSE | 1 | Hahn_only | 1.066 | 6.02E-10 | TRUE | TRUE |

| gene | hahn_logFC | hahn_padj | meyer_logFC | meyer_FDR | direction | sig_hahn | sig_meyer | n_sig_bulk | sig_source | sc_logFC_pseudobulk | sc_adjP_pseudobulk | sc_same_direction | sc_sig_adjP_lt0.05 |
|---|---|---|---|---|---|---|---|---|---|---|---|---|---|
| LCN12 | 1.625421557 | 1.60252E-15 | 0.230636501403514 | 0.757089162472205 | 1 | TRUE | FALSE | 1 | Hahn_only | 0.564 | 0.1358 | TRUE | FALSE |
| LEMD3 | -0.315746382 | 1.9782E-12 | -0.080143482796025 | 0.757089162472205 | -1 | TRUE | FALSE | 1 | Hahn_only | -0.111 | 0.05727 | TRUE | FALSE |
| BCL10 | -0.197625186 | 0.003892769 | -0.138069607434143 | 0.753308267081412 | -1 | TRUE | FALSE | 1 | Hahn_only | 0.139 | 0.1666 | FALSE | FALSE |
| RBBP5 | -0.127004529 | 0.028556121 | -0.0711272258993958 | 0.729315508893302 | -1 | TRUE | FALSE | 1 | Hahn_only | 0.084 | 0.1021 | FALSE | FALSE |
| IL11RA | 0.425557185 | 0.0000000226302 | 0.0838222426480284 | 0.757873694270655 | 1 | TRUE | FALSE | 1 | Hahn_only | 0.299 | 0.02245 | TRUE | TRUE |
| ISG20L2 | -0.262032087 | 0.00000000217536 | -0.0987126191319866 | 0.757893138187692 | -1 | TRUE | FALSE | 1 | Hahn_only | -0.203 | 0.0201 | TRUE | TRUE |
| AC093227.1 | 0.5178269 | 0.0000000706553 | 0.269632972697531 | 0.757893138187692 | 1 | TRUE | FALSE | 1 | Hahn_only | 0.304 | 0.219 | TRUE | FALSE |
| NDUFB5 | 0.229503712 | 0.0000131868 | 0.0698729192724694 | 0.757893138187692 | 1 | TRUE | FALSE | 1 | Hahn_only | -0.09 | 0.5811 | FALSE | FALSE |
| AC096677.1 | 0.866884179 | 0.000000179024 | 0.251606148648491 | 0.758075914644108 | 1 | TRUE | FALSE | 1 | Hahn_only | 0.254 | 0.07167 | TRUE | FALSE |
| CNTN3 | -1.608247896 | 0.00000000480671 | -0.263031243967247 | 0.758192236048791 | -1 | TRUE | FALSE | 1 | Hahn_only | -1.482 | 0.000002446 | TRUE | TRUE |
| SIRT1 | -0.227625424 | 0.000851005 | -0.0873358133947809 | 0.757543839353022 | -1 | TRUE | FALSE | 1 | Hahn_only | -0.086 | 0.1519 | TRUE | FALSE |
| AC022706.1 | -0.882514394 | 0.0000284945 | -0.269660937990157 | 0.758409479275612 | -1 | TRUE | FALSE | 1 | Hahn_only | | | | FALSE |
| AL133355.1 | -0.229780269 | 0.000527081 | -0.188664180927306 | 0.758075914644108 | -1 | TRUE | FALSE | 1 | Hahn_only | | | | FALSE |
| LURAP1L | 0.817078057 | 0.00000000234376 | 0.205930370697037 | 0.758612710902422 | 1 | TRUE | FALSE | 1 | Hahn_only | 0.503 | 0.01312 | TRUE | TRUE |
| LMCD1 | -0.727972806 | 0.00000000660063 | -0.133120878769695 | 0.758612710902422 | -1 | TRUE | FALSE | 1 | Hahn_only | 0.011 | 0.9667 | FALSE | FALSE |
| ZC3H7B | -0.175563795 | 0.0000295372 | -0.0455591664227561 | 0.758612710902422 | -1 | TRUE | FALSE | 1 | Hahn_only | -0.112 | 0.02327 | TRUE | TRUE |
| RPL10P9 | 1.078820033 | 0.0000535402 | 0.60018221702336 | 0.758612710902422 | 1 | TRUE | FALSE | 1 | Hahn_only | | | | FALSE |
| SYDE2 | -0.321614667 | 0.000804181 | -0.0706319415551403 | 0.757893138187692 | -1 | TRUE | FALSE | 1 | Hahn_only | 0.33 | 0.04217 | FALSE | TRUE |
| SART1 | -0.154429681 | 0.001609158 | -0.059554654187031 | 0.757089162472205 | -1 | TRUE | FALSE | 1 | Hahn_only | -0.221 | 0.0003156 | TRUE | TRUE |
| DDX60 | 0.451049259 | 0.000000175123 | 0.101779632674691 | 0.758869123835226 | 1 | TRUE | FALSE | 1 | Hahn_only | 1.17 | 0.000000003175 | TRUE | TRUE |
| C15orf56 | 0.696127766 | 0.0000080145 | 0.379600027328531 | 0.758874743040787 | 1 | TRUE | FALSE | 1 | Hahn_only | | | | FALSE |
| VSIR | -0.357892928 | 0.000291013 | -0.106268986831423 | 0.758612710902422 | -1 | TRUE | FALSE | 1 | Hahn_only | 0.058 | 0.6339 | FALSE | FALSE |
| COL21A1 | 0.353959774 | 0.008009837 | 0.177280115037788 | 0.751152452003014 | 1 | TRUE | FALSE | 1 | Hahn_only | 0.352 | 0.09075 | TRUE | FALSE |
| IQCG | 0.229999464 | 0.006365089 | 0.114306359793222 | 0.752885209125514 | 1 | TRUE | FALSE | 1 | Hahn_only | -0.123 | 0.007423 | FALSE | TRUE |
| C4orf33 | 0.25257866 | 0.001203318 | 0.132475179435359 | 0.758075914644108 | 1 | TRUE | FALSE | 1 | Hahn_only | 0.337 | 0.0002567 | TRUE | TRUE |
| GSTT2B | 0.953193929 | 0.001247982 | 0.521466060594678 | 0.758075914644108 | 1 | TRUE | FALSE | 1 | Hahn_only | 0.004 | 0.9827 | TRUE | FALSE |
| ARL1 | 0.147409349 | 0.000719933 | 0.0582631930870479 | 0.758612710902422 | 1 | TRUE | FALSE | 1 | Hahn_only | 0.008 | 0.9699 | TRUE | FALSE |
| DPYSL2 | -0.221545884 | 0.001194278 | -0.059633846702857 | 0.758327068797288 | -1 | TRUE | FALSE | 1 | Hahn_only | -0.166 | 0.17 | TRUE | FALSE |
| GGT5 | -1.819481155 | 2.82312E-60 | -0.145975412350154 | 0.759562514118006 | -1 | TRUE | FALSE | 1 | Hahn_only | -1.639 | 4.81E-11 | TRUE | TRUE |
| TSC22D3 | -0.956066169 | 1.28392E-16 | -0.114580768011363 | 0.759562514118006 | -1 | TRUE | FALSE | 1 | Hahn_only | -1.261 | 5.503E-11 | TRUE | TRUE |
| PPP1CC | -0.437359341 | 5.48561E-14 | -0.0712746491143822 | 0.759562514118006 | -1 | TRUE | FALSE | 1 | Hahn_only | -0.133 | 0.2184 | TRUE | FALSE |
| PKN1 | -0.374661673 | 1.76232E-12 | -0.0524196448676969 | 0.759562514118006 | -1 | TRUE | FALSE | 1 | Hahn_only | 0.033 | 0.6732 | FALSE | FALSE |
| PLIN4 | -0.447278327 | 0.00000701109 | -0.0885941011691463 | 0.759562514118006 | -1 | TRUE | FALSE | 1 | Hahn_only | -0.753 | 0.001543 | TRUE | TRUE |
| TMEM39A | -0.199579451 | 0.00000820969 | -0.098506016917521 | 0.759562514118006 | -1 | TRUE | FALSE | 1 | Hahn_only | -0.314 | 0.0001305 | TRUE | TRUE |
| COX18 | 0.143200965 | 0.006113756 | 0.087777087856518 | 0.753506235933281 | 1 | TRUE | FALSE | 1 | Hahn_only | 0.121 | 0.1195 | TRUE | FALSE |
| MYLIP | -0.210023613 | 0.032930867 | -0.134123225332703 | 0.727045602065803 | -1 | TRUE | FALSE | 1 | Hahn_only | -0.043 | 0.7801 | TRUE | FALSE |
| ZC3H12A | -0.951183537 | 3.31109E-14 | -0.273928843479567 | 0.760056695747693 | -1 | TRUE | FALSE | 1 | Hahn_only | -1.169 | 0.0002442 | TRUE | TRUE |
| PCK2 | -0.954138797 | 3.1427E-14 | -0.222560500093538 | 0.760366731100194 | -1 | TRUE | FALSE | 1 | Hahn_only | -0.427 | 0.0001048 | TRUE | TRUE |
| GPAT4 | -0.410230749 | 6.0355E-31 | -0.0617016553167743 | 0.760528570645863 | -1 | TRUE | FALSE | 1 | Hahn_only | -0.143 | 0.01095 | TRUE | TRUE |
| LSM12P1 | -0.374373353 | 0.000000234369 | -0.312698651438938 | 0.760528570645863 | -1 | TRUE | FALSE | 1 | Hahn_only | | | | FALSE |
| CIB2 | 0.965483617 | 0.000000261255 | 0.323461257239744 | 0.760528570645863 | 1 | TRUE | FALSE | 1 | Hahn_only | 0.284 | 0.2941 | TRUE | FALSE |
| ZNF736 | 0.581404548 | 0.000000669649 | 0.0935975482055199 | 0.760528570645863 | 1 | TRUE | FALSE | 1 | Hahn_only | 0.32 | 0.001603 | TRUE | TRUE |
| SMAD3 | -0.295621314 | 0.00000336934 | -0.0773589354641639 | 0.760528570645863 | -1 | TRUE | FALSE | 1 | Hahn_only | -0.551 | 0.000009465 | TRUE | TRUE |
| RALGAPA1 | -0.238449926 | 0.00000905875 | -0.0524347511943287 | 0.760528570645863 | -1 | TRUE | FALSE | 1 | Hahn_only | 0.033 | 0.4518 | FALSE | FALSE |
| AC021078.1 | 0.445798729 | 0.0000111763 | 0.0875206903440627 | 0.760528570645863 | 1 | TRUE | FALSE | 1 | Hahn_only | | | | FALSE |
| PDCD6 | 0.183048952 | 0.0000308637 | 0.0710133504298707 | 0.760528570645863 | 1 | TRUE | FALSE | 1 | Hahn_only | -0.047 | 0.4106 | FALSE | FALSE |
| HEBP1 | -0.221200916 | 0.0000875511 | -0.0799869955394957 | 0.760528570645863 | -1 | TRUE | FALSE | 1 | Hahn_only | -0.317 | 0.02068 | TRUE | TRUE |
| SLC41A3 | -0.230866715 | 0.0000996025 | -0.082489975628233 | 0.760528570645863 | -1 | TRUE | FALSE | 1 | Hahn_only | 0.18 | 0.1892 | FALSE | FALSE |
| RBMS2 | -0.204326584 | 0.000179811 | -0.0705953684971349 | 0.760528570645863 | -1 | TRUE | FALSE | 1 | Hahn_only | 0.152 | 0.1265 | FALSE | FALSE |
| ATP10A | -0.888216318 | 2.46054E-10 | -0.237447621517573 | 0.761243338729513 | -1 | TRUE | FALSE | 1 | Hahn_only | -0.478 | 0.02948 | TRUE | TRUE |
| NFXL1 | -0.21426308 | 0.001705295 | -0.0946952453675957 | 0.759587596197687 | -1 | TRUE | FALSE | 1 | Hahn_only | 1.329 | 0.000003042 | FALSE | TRUE |
| RPSAP58 | -0.457410736 | 0.046125492 | -0.439499448656356 | 0.715648755591338 | -1 | TRUE | FALSE | 1 | Hahn_only | | | | FALSE |
| PGBD5 | 0.358861665 | 0.001384358 | 0.124224384301533 | 0.760644972632849 | 1 | TRUE | FALSE | 1 | Hahn_only | 0.452 | 0.001736 | TRUE | TRUE |
| NAV2-AS2 | 0.873303685 | 1.61856E-19 | 0.0948365235057268 | 0.76220435856039 | 1 | TRUE | FALSE | 1 | Hahn_only | 0.98 | 0.00001909 | TRUE | TRUE |
| LIMD2 | 1.251691071 | 3.1691E-11 | 0.272687806646534 | 0.76220435856039 | 1 | TRUE | FALSE | 1 | Hahn_only | | | | FALSE |
| SH3BGRL3 | -0.479978154 | 0.000094122 | -0.143337920379052 | 0.76220435856039 | -1 | TRUE | FALSE | 1 | Hahn_only | | | | FALSE |

| gene | hahn_logFC | hahn_padj | meyer_logFC | meyer_FDR | direction | sig_hahn | sig_meyer | n_sig_bulk | sig_source | sc_logFC_pseudobulk | sc_adjP_pseudobulk | sc_same_direction | sc_sig_adjP_lt0.05 |
|---|---|---|---|---|---|---|---|---|---|---|---|---|---|
| PGM5 | 0.117413125 | 0.035406937 | 0.0700927635321283 | 0.727143140662076 | 1 | TRUE | FALSE | 1 | Hahn_only | 0.476 | 0.0009546 | TRUE | TRUE |
| NCOA7 | -0.859865322 | 2.28213E-29 | -0.0934163305311276 | 0.762874613247359 | -1 | TRUE | FALSE | 1 | Hahn_only | -0.345 | 0.008739 | TRUE | TRUE |
| CASZ1 | -0.27645241 | 0.00000963362 | -0.059167494298035 | 0.762916960836355 | -1 | TRUE | FALSE | 1 | Hahn_only | -0.05 | 0.7757 | TRUE | FALSE |
| CAMTA1 | 0.299149643 | 0.00000000696994 | 0.0851976485502585 | 0.76303388860562 | 1 | TRUE | FALSE | 1 | Hahn_only | -0.052 | 0.3567 | FALSE | FALSE |
| ARHGAP44 | -0.143073252 | 0.015371559 | -0.11458243885054 | 0.74790133940404 | -1 | TRUE | FALSE | 1 | Hahn_only | 0.564 | 0.000000005285 | FALSE | TRUE |
| PCDHB15 | 0.386992286 | 0.000457996 | 0.190673468702597 | 0.762916960836355 | 1 | TRUE | FALSE | 1 | Hahn_only | 0.396 | 0.07627 | TRUE | FALSE |
| ZNF780A | 0.313550733 | 0.0000259188 | 0.0803677816457287 | 0.763366942651845 | 1 | TRUE | FALSE | 1 | Hahn_only | 0.083 | 0.5231 | TRUE | FALSE |
| IFFO1 | 0.543757525 | 1.79302E-11 | 0.0670350013194974 | 0.763419057770159 | 1 | TRUE | FALSE | 1 | Hahn_only | 0.308 | 0.002105 | TRUE | TRUE |
| SNHG5 | -0.359194492 | 0.02920753 | -0.124192284762242 | 0.73423456796992 | -1 | TRUE | FALSE | 1 | Hahn_only | 0.312 | 0.00009081 | FALSE | TRUE |
| COQ8A | -0.397548096 | 0.0000000611134 | -0.0971790982745751 | 0.763580028151352 | -1 | TRUE | FALSE | 1 | Hahn_only | -0.701 | 0.0000731 | TRUE | TRUE |
| DOT1L | -0.38116798 | 0.0000228665 | -0.0989096118139727 | 0.763580028151352 | -1 | TRUE | FALSE | 1 | Hahn_only | -0.423 | 0.00003678 | TRUE | TRUE |
| ANKRD10-IT1 | 0.263197992 | 0.042135607 | 0.123769270884655 | 0.722058504742872 | 1 | TRUE | FALSE | 1 | Hahn_only | | | | FALSE |
| UQCC2 | 0.492360834 | 4.30653E-17 | 0.0658561570137807 | 0.764226531394178 | 1 | TRUE | FALSE | 1 | Hahn_only | 0.262 | 0.007217 | TRUE | TRUE |
| RHOU | -1.367172779 | 1.60464E-26 | -0.282155108090066 | 0.764643661132836 | -1 | TRUE | FALSE | 1 | Hahn_only | -0.718 | 0.0009169 | TRUE | TRUE |
| RGS4 | 1.475827418 | 8.37604E-12 | 0.577871003562109 | 0.764874714528902 | 1 | TRUE | FALSE | 1 | Hahn_only | | | | FALSE |
| HM13 | -0.269154716 | 0.0000000116758 | -0.0671907090182636 | 0.764912442311997 | -1 | TRUE | FALSE | 1 | Hahn_only | -0.131 | 0.04178 | TRUE | TRUE |
| SYNGR2 | -0.243720869 | 0.002715447 | -0.0876522191313482 | 0.762487158337391 | -1 | TRUE | FALSE | 1 | Hahn_only | -0.305 | 0.3156 | TRUE | FALSE |
| NOL4L | 0.231480891 | 0.007670459 | 0.117231015681242 | 0.757893138187692 | 1 | TRUE | FALSE | 1 | Hahn_only | 0.783 | 0.0000005136 | TRUE | TRUE |
| SLC25A20 | -0.187006464 | 0.020966313 | -0.147923599019373 | 0.744871525752723 | -1 | TRUE | FALSE | 1 | Hahn_only | -0.364 | 0.05267 | TRUE | FALSE |
| ETNPPL | -0.777731673 | 0.003278584 | -0.26404170213777 | 0.76303388860562 | -1 | TRUE | FALSE | 1 | Hahn_only | | | | FALSE |
| COL7A1 | 0.365339331 | 0.0218795 | 0.139995562945361 | 0.745175327375525 | 1 | TRUE | FALSE | 1 | Hahn_only | -0.129 | 0.5376 | FALSE | FALSE |
| CDK2 | -0.326768676 | 0.0000122185 | -0.150067514727648 | 0.767827214673254 | -1 | TRUE | FALSE | 1 | Hahn_only | -0.296 | 0.119 | TRUE | FALSE |
| TMEM19 | -0.146833889 | 0.004906494 | -0.0731876454899043 | 0.763111785486658 | -1 | TRUE | FALSE | 1 | Hahn_only | -0.09 | 0.5155 | TRUE | FALSE |
| THOC6 | -0.236232664 | 0.005078506 | -0.168152728068777 | 0.76303388860562 | -1 | TRUE | FALSE | 1 | Hahn_only | -0.477 | 0.02078 | TRUE | TRUE |
| SLC1A1 | -0.680732079 | 0.00000221015 | -0.174282127741565 | 0.768439458524611 | -1 | TRUE | FALSE | 1 | Hahn_only | 0.18 | 0.298 | FALSE | FALSE |
| RPS6 | -0.138148094 | 0.016108059 | -0.0872454840447828 | 0.75255849483028 | -1 | TRUE | FALSE | 1 | Hahn_only | | | | FALSE |
| METTL1 | -0.34605732 | 0.003261703 | -0.251291595135572 | 0.765505822734214 | -1 | TRUE | FALSE | 1 | Hahn_only | | | | FALSE |
| ADCY1 | -0.426967148 | 0.00455243 | -0.0904179954476306 | 0.764564215338733 | -1 | TRUE | FALSE | 1 | Hahn_only | 0.453 | 0.0111 | FALSE | TRUE |
| GUK1 | 0.254548511 | 0.00000154628 | 0.0595898292495328 | 0.769278787032277 | 1 | TRUE | FALSE | 1 | Hahn_only | 0.204 | 0.2466 | TRUE | FALSE |
| ICA1L | 0.300019799 | 0.000515712 | 0.117173470023002 | 0.768827643144213 | 1 | TRUE | FALSE | 1 | Hahn_only | 0.098 | 0.2843 | TRUE | FALSE |
| GNB2 | -0.176941487 | 0.000483462 | -0.0764471998386592 | 0.769278787032277 | -1 | TRUE | FALSE | 1 | Hahn_only | -0.49 | 0.06743 | TRUE | FALSE |
| C9orf24 | 1.040948963 | 1.89651E-23 | 0.232337559782051 | 0.77005214088304 | 1 | TRUE | FALSE | 1 | Hahn_only | 0.335 | 0.0007707 | TRUE | TRUE |
| SLC43A2 | 0.5606365 | 0.00000634557 | 0.12953416876721 | 0.77005214088304 | 1 | TRUE | FALSE | 1 | Hahn_only | 0.138 | 0.4106 | TRUE | FALSE |
| SLFN13 | 0.731696039 | 0.0000224263 | 0.182090119767777 | 0.77005214088304 | 1 | TRUE | FALSE | 1 | Hahn_only | 1.182 | 0.00005177 | TRUE | TRUE |
| PORCN | -0.40377129 | 0.00000000136931 | -0.145473857948407 | 0.770438704810541 | -1 | TRUE | FALSE | 1 | Hahn_only | -0.335 | 0.02444 | TRUE | TRUE |
| IFITM2 | -0.943272887 | 1.76871E-12 | -0.130118375608958 | 0.770537995788684 | -1 | TRUE | FALSE | 1 | Hahn_only | -1.442 | 0.00005359 | TRUE | TRUE |
| CHRAC1 | -0.396781842 | 0.0000000105049 | -0.0886406465377285 | 0.770537995788684 | -1 | TRUE | FALSE | 1 | Hahn_only | | | | FALSE |
| KCNA4 | 0.289693749 | 0.036531622 | 0.247829080919437 | 0.734124095454405 | 1 | TRUE | FALSE | 1 | Hahn_only | -0.003 | 0.9944 | FALSE | FALSE |
| ECD | 0.100002985 | 0.011847709 | 0.0716983506714471 | 0.758869123835226 | 1 | TRUE | FALSE | 1 | Hahn_only | 0.004 | 0.9518 | TRUE | FALSE |
| DUSP28 | 0.506523635 | 4.83141E-13 | 0.120529856690519 | 0.770796111405016 | 1 | TRUE | FALSE | 1 | Hahn_only | -0.095 | 0.6379 | FALSE | FALSE |
| KLF11 | -0.379330662 | 0.001173992 | -0.0988680158121931 | 0.769692512798346 | -1 | TRUE | FALSE | 1 | Hahn_only | -0.18 | 0.1 | TRUE | FALSE |
| ESRRA | -0.490188434 | 3.44254E-16 | -0.0674864679124705 | 0.770937071559827 | -1 | TRUE | FALSE | 1 | Hahn_only | -0.844 | 0.0000001045 | TRUE | TRUE |
| MT-RNR2 | 0.46838538 | 0.0000000123064 | 0.160818088557874 | 0.771218418344245 | 1 | TRUE | FALSE | 1 | Hahn_only | | | | FALSE |
| TPBG | -0.272070113 | 0.037155645 | -0.278101200037709 | 0.73423456796992 | -1 | TRUE | FALSE | 1 | Hahn_only | -0.265 | 0.2077 | TRUE | FALSE |
| FRMD5 | 0.285091974 | 0.004773263 | 0.0993002608881129 | 0.766729921333369 | 1 | TRUE | FALSE | 1 | Hahn_only | 0.005 | 0.9835 | TRUE | FALSE |
| TCAF1 | -0.171695147 | 0.029467333 | -0.0843016690067998 | 0.742214022047481 | -1 | TRUE | FALSE | 1 | Hahn_only | -0.005 | 0.952 | TRUE | FALSE |
| ASB13 | -0.170996557 | 0.001124344 | -0.116770541810618 | 0.770949524464492 | -1 | TRUE | FALSE | 1 | Hahn_only | -0.215 | 0.04656 | TRUE | TRUE |
| GAPDH | 0.105157662 | 0.033667054 | 0.0730820141795577 | 0.738539821275154 | 1 | TRUE | FALSE | 1 | Hahn_only | | | | FALSE |
| CETN2 | 0.24736737 | 0.0000173513 | 0.0728277732264242 | 0.772275162381483 | 1 | TRUE | FALSE | 1 | Hahn_only | | | | FALSE |
| TBC1D10A | -0.220525472 | 0.028187012 | -0.137476834573734 | 0.744717464155363 | -1 | TRUE | FALSE | 1 | Hahn_only | -0.514 | 0.000008185 | TRUE | TRUE |
| SF3B2 | -0.205900334 | 1.99513E-10 | -0.0502733717442408 | 0.772946024579645 | -1 | TRUE | FALSE | 1 | Hahn_only | -0.157 | 0.01472 | TRUE | TRUE |
| ZNF252P | -0.248055646 | 0.004368794 | -0.0788294296748234 | 0.768827643144213 | -1 | TRUE | FALSE | 1 | Hahn_only | | | | FALSE |
| RPL4 | -0.111126214 | 0.027677089 | -0.0731081665392802 | 0.74564294777655 | -1 | TRUE | FALSE | 1 | Hahn_only | | | | FALSE |
| IFI6 | 0.959613099 | 3.84191E-11 | 0.243791126036839 | 0.773482017677706 | 1 | TRUE | FALSE | 1 | Hahn_only | 0.954 | 0.0005566 | TRUE | TRUE |
| DDAH2 | 0.30723656 | 0.0000704655 | 0.123853052525417 | 0.77353388429441 | 1 | TRUE | FALSE | 1 | Hahn_only | 0.36 | 0.185 | TRUE | FALSE |
| LONP2 | -0.080793766 | 0.021419606 | -0.0444114790766043 | 0.752985941248439 | -1 | TRUE | FALSE | 1 | Hahn_only | -0.034 | 0.4707 | TRUE | FALSE |

| gene | hahn_logFC | hahn_padj | meyer_logFC | meyer_FDR | direction | sig_hahn | sig_meyer | n_sig_bulk | sig_source | sc_logFC_pseudobulk | sc_adjP_pseudobulk | sc_same_direction | sc_sig_adjP_lt0.05 |
|---|---|---|---|---|---|---|---|---|---|---|---|---|---|
| ZNF578 | 0.349308408 | 0.007419861 | 0.194303061881167 | 0.767170681703901 | 1 | TRUE | FALSE | 1 | Hahn_only | 0.33 | 0.002734 | TRUE | TRUE |
| MXRA5 | 1.827161377 | 3.24549E-16 | 0.35792170102886 | 0.774668472370108 | 1 | TRUE | FALSE | 1 | Hahn_only | 2.269 | 0.00006079 | TRUE | TRUE |
| MECP2 | -0.229177052 | 0.00000847435 | -0.0520628683147181 | 0.774668472370108 | -1 | TRUE | FALSE | 1 | Hahn_only | -0.082 | 0.1046 | TRUE | FALSE |
| BBS7 | -0.261207293 | 0.000111108 | -0.110971084523767 | 0.774887295761053 | -1 | TRUE | FALSE | 1 | Hahn_only | 0.357 | 0.004302 | FALSE | TRUE |
| FMO2 | -0.494436977 | 0.000452652 | -0.193487436689274 | 0.774668472370108 | -1 | TRUE | FALSE | 1 | Hahn_only | -0.169 | 0.4032 | TRUE | FALSE |
| LYRM4 | -0.15898205 | 0.017080564 | -0.100804441598682 | 0.758075914644108 | -1 | TRUE | FALSE | 1 | Hahn_only | -0.082 | 0.244 | TRUE | FALSE |
| ARFIP2 | -0.260698372 | 0.00000176158 | -0.0864501730541413 | 0.775351760631994 | -1 | TRUE | FALSE | 1 | Hahn_only | -0.17 | 0.06295 | TRUE | FALSE |
| PHB | -0.100577921 | 0.042976451 | -0.0736774325495447 | 0.732616107363116 | -1 | TRUE | FALSE | 1 | Hahn_only | -0.034 | 0.9235 | TRUE | FALSE |
| DCLRE1A | -0.383019691 | 1.07815E-10 | -0.08649191940469 | 0.775593139349331 | -1 | TRUE | FALSE | 1 | Hahn_only | -0.048 | 0.7317 | TRUE | FALSE |
| SLC2A8 | -0.155752812 | 0.024244272 | -0.126987893685443 | 0.751486702712324 | -1 | TRUE | FALSE | 1 | Hahn_only | -0.212 | 0.05219 | TRUE | FALSE |
| SLC22A3 | -0.387980572 | 0.02388223 | -0.270337938802553 | 0.751852114573913 | -1 | TRUE | FALSE | 1 | Hahn_only | -0.492 | 0.1641 | TRUE | FALSE |
| IST1 | -0.106468695 | 0.001081317 | -0.0448370347706919 | 0.774668472370108 | -1 | TRUE | FALSE | 1 | Hahn_only | -0.238 | 0.00000008246 | TRUE | TRUE |
| MLIP | -0.585772811 | 6.62179E-19 | -0.071185965364442 | 0.77578316051634 | -1 | TRUE | FALSE | 1 | Hahn_only | -0.643 | 0.005147 | TRUE | TRUE |
| DPY19L1 | -0.184378752 | 0.004985198 | -0.078338367787919 | 0.770937071559827 | -1 | TRUE | FALSE | 1 | Hahn_only | 0.027 | 0.8013 | FALSE | FALSE |
| ZNF547 | 0.578058041 | 3.0411E-11 | 0.216547059314548 | 0.776028228457653 | 1 | TRUE | FALSE | 1 | Hahn_only | 0.231 | 0.05252 | TRUE | FALSE |
| RBM17 | -0.226211614 | 0.00000000227329 | -0.0504329674261782 | 0.776028228457653 | -1 | TRUE | FALSE | 1 | Hahn_only | -0.313 | 0.00001498 | TRUE | TRUE |
| KCMF1 | -0.401604221 | 2.12379E-22 | -0.049410248564254 | 0.776153740487874 | -1 | TRUE | FALSE | 1 | Hahn_only | -0.315 | 0.00000009942 | TRUE | TRUE |
| PDE4A | -0.507619046 | 0.0000299884 | -0.11123558280589 | 0.776357749449049 | -1 | TRUE | FALSE | 1 | Hahn_only | -0.115 | 0.2367 | TRUE | FALSE |
| C1orf53 | 0.692337198 | 0.00000000378826 | 0.31421225938744 | 0.776502114985075 | 1 | TRUE | FALSE | 1 | Hahn_only | | | | FALSE |
| ZNF776 | -0.235216591 | 0.00000999066 | -0.0608349324003984 | 0.776603549127318 | -1 | TRUE | FALSE | 1 | Hahn_only | -0.018 | 0.8726 | TRUE | FALSE |
| KCNK13 | 0.983775162 | 0.005761688 | 0.578450494727943 | 0.770937071559827 | 1 | TRUE | FALSE | 1 | Hahn_only | 1.032 | 0.02706 | TRUE | TRUE |
| SAP30 | -0.174630352 | 0.031822264 | -0.090115317656858 | 0.744918010317811 | -1 | TRUE | FALSE | 1 | Hahn_only | -0.33 | 0.05532 | TRUE | FALSE |
| TCEANC | 0.555293099 | 1.01465E-16 | 0.134139013346985 | 0.776855664204555 | 1 | TRUE | FALSE | 1 | Hahn_only | 0.743 | 0.000002686 | TRUE | TRUE |
| CNPY2 | 0.41199266 | 0.001000349 | 0.160045594531536 | 0.775881229372164 | 1 | TRUE | FALSE | 1 | Hahn_only | -0.056 | 0.3057 | FALSE | FALSE |
| CCDC9 | -0.193050945 | 0.000367632 | -0.0599334127028447 | 0.776768546378699 | -1 | TRUE | FALSE | 1 | Hahn_only | -0.323 | 0.0001064 | TRUE | TRUE |
| GSTM4 | -0.129370559 | 0.043354676 | -0.110094255619919 | 0.73423456796992 | -1 | TRUE | FALSE | 1 | Hahn_only | 0.251 | 0.0781 | FALSE | FALSE |
| PPM1H | 0.31979314 | 0.002065924 | 0.102709832120837 | 0.775682271579938 | 1 | TRUE | FALSE | 1 | Hahn_only | 1.129 | 0.0000001282 | TRUE | TRUE |
| MAN2B1 | -0.504094341 | 3.81453E-12 | -0.119393029138248 | 0.777884058560792 | -1 | TRUE | FALSE | 1 | Hahn_only | -0.185 | 0.01285 | TRUE | TRUE |
| MSX1 | -0.462817714 | 0.000447846 | -0.223277596562569 | 0.777905619249856 | -1 | TRUE | FALSE | 1 | Hahn_only | | | | FALSE |
| BCORL1 | -0.351871599 | 0.00000395139 | -0.0828100113320113 | 0.77846803582712 | -1 | TRUE | FALSE | 1 | Hahn_only | 0.055 | 0.5158 | FALSE | FALSE |
| PRPS2 | -0.360740825 | 0.000263268 | -0.154396882955039 | 0.778498892363563 | -1 | TRUE | FALSE | 1 | Hahn_only | 0.016 | 0.9484 | FALSE | FALSE |
| ACSS3 | -0.498617202 | 5.6101E-14 | -0.0607154592344477 | 0.779019271822908 | -1 | TRUE | FALSE | 1 | Hahn_only | -0.407 | 0.001256 | TRUE | TRUE |
| BIN2 | 0.874610699 | 0.0000419163 | 0.188475308779863 | 0.779019271822908 | 1 | TRUE | FALSE | 1 | Hahn_only | 0.618 | 0.003359 | TRUE | TRUE |
| COA3 | 0.222858668 | 0.000397238 | 0.109715788063468 | 0.779019271822908 | 1 | TRUE | FALSE | 1 | Hahn_only | | | | FALSE |
| NAPEPLD | 0.352874409 | 0.0000104667 | 0.0806002014228303 | 0.779423946057219 | 1 | TRUE | FALSE | 1 | Hahn_only | 0.281 | 0.0001628 | TRUE | TRUE |
| CORO6 | 0.338390444 | 0.0000424657 | 0.0746308832773441 | 0.779423946057219 | 1 | TRUE | FALSE | 1 | Hahn_only | -0.625 | 0.0001557 | FALSE | TRUE |
| ITSN2 | -0.519497889 | 1.86463E-10 | -0.0442366268419038 | 0.779480971654997 | -1 | TRUE | FALSE | 1 | Hahn_only | -0.153 | 0.02854 | TRUE | TRUE |
| SLC30A1 | 0.185875852 | 0.021002287 | 0.0824616044880663 | 0.758612710902422 | 1 | TRUE | FALSE | 1 | Hahn_only | 0.592 | 0.2252 | TRUE | FALSE |
| ANKRD12 | -0.277257109 | 0.000182661 | -0.048523273604644 | 0.779698785272686 | -1 | TRUE | FALSE | 1 | Hahn_only | -0.147 | 0.003234 | TRUE | TRUE |
| VAC14 | -0.1283636 | 0.009762795 | -0.0645022183331955 | 0.770254658199568 | -1 | TRUE | FALSE | 1 | Hahn_only | -0.086 | 0.1754 | TRUE | FALSE |
| SHMT1 | -0.750349059 | 2.40011E-16 | -0.112729697488172 | 0.780039280339452 | -1 | TRUE | FALSE | 1 | Hahn_only | -0.666 | 0.0000001836 | TRUE | TRUE |
| SHPRH | -0.158378523 | 0.007161328 | -0.0603312807447584 | 0.772907894373663 | -1 | TRUE | FALSE | 1 | Hahn_only | 0.065 | 0.1635 | FALSE | FALSE |
| C7 | -0.798934233 | 0.0000464839 | -0.182294325283987 | 0.780039280339452 | -1 | TRUE | FALSE | 1 | Hahn_only | -0.805 | 0.005024 | TRUE | TRUE |
| GLE1 | 0.113806509 | 0.000634569 | 0.0574494576301984 | 0.779480971654997 | 1 | TRUE | FALSE | 1 | Hahn_only | 0.086 | 0.09766 | TRUE | FALSE |
| ATP2A2 | -0.565573738 | 0.000000034736 | -0.079682696651673 | 0.780288215712883 | -1 | TRUE | FALSE | 1 | Hahn_only | -0.795 | 0.0004324 | TRUE | TRUE |
| NTAN1 | -0.219200787 | 0.001652689 | -0.137825596249606 | 0.779017029335879 | -1 | TRUE | FALSE | 1 | Hahn_only | 0.041 | 0.7806 | FALSE | FALSE |
| MMP14 | -0.866110143 | 4.12943E-24 | -0.124395600332622 | 0.780940055683318 | -1 | TRUE | FALSE | 1 | Hahn_only | -0.639 | 0.0001609 | TRUE | TRUE |
| ACKR1 | -1.751021228 | 6.83174E-19 | -0.348496307871339 | 0.7810173802663 | -1 | TRUE | FALSE | 1 | Hahn_only | -1.357 | 0.0004381 | TRUE | TRUE |
| BORCS7 | 0.349891876 | 0.00000230514 | 0.0885688162295118 | 0.7810173802663 | 1 | TRUE | FALSE | 1 | Hahn_only | -0.008 | 0.9376 | FALSE | FALSE |
| EHD2 | -0.29885246 | 0.001043148 | -0.0798836552677545 | 0.780039280339452 | -1 | TRUE | FALSE | 1 | Hahn_only | -0.003 | 0.9865 | TRUE | FALSE |
| GDAP1 | 0.386460414 | 0.001056445 | 0.129375536270519 | 0.780039280339452 | 1 | TRUE | FALSE | 1 | Hahn_only | 0.336 | 0.002764 | TRUE | TRUE |
| MYO5C | -0.393940799 | 0.003512237 | -0.128536541224592 | 0.777794396956357 | -1 | TRUE | FALSE | 1 | Hahn_only | 0.35 | 0.05102 | FALSE | FALSE |
| PNPLA4 | 0.193291744 | 0.00281283 | 0.0760769163984763 | 0.778498892363563 | 1 | TRUE | FALSE | 1 | Hahn_only | 0.044 | 0.7831 | TRUE | FALSE |
| PKD1L2 | 0.423024973 | 0.030584071 | 0.179152583569031 | 0.750744393730887 | 1 | TRUE | FALSE | 1 | Hahn_only | | | | FALSE |
| MAP3K8 | -1.025591029 | 8.92588E-20 | -0.161395279799431 | 0.781543952403421 | -1 | TRUE | FALSE | 1 | Hahn_only | -0.662 | 0.000002053 | TRUE | TRUE |
| NGF | -0.904379361 | 2.2489E-13 | -0.237929083901283 | 0.781820551836983 | -1 | TRUE | FALSE | 1 | Hahn_only | -0.54 | 0.008342 | TRUE | TRUE |

| gene | hahn_logFC | hahn_padj | meyer_logFC | meyer_FDR | direction | sig_hahn | sig_meyer | n_sig_bulk | sig_source | sc_logFC_pseudobulk | sc_adjP_pseudobulk | sc_same_direction | sc_sig_adjP_lt0.05 |
|---|---|---|---|---|---|---|---|---|---|---|---|---|---|
| AC073508.3 | 0.525557721 | 2.01727E-11 | 0.169331328400415 | 0.782044508838089 | 1 | TRUE | FALSE | 1 | Hahn_only | | | | FALSE |
| PCNX3 | -0.144428121 | 0.009303319 | -0.0690499596717974 | 0.772875339647209 | -1 | TRUE | FALSE | 1 | Hahn_only | -0.198 | 0.0721 | TRUE | FALSE |
| UEVLD | -0.304983252 | 0.0000000183112 | -0.0684064366275844 | 0.782439642473182 | -1 | TRUE | FALSE | 1 | Hahn_only | 0.008 | 0.8919 | FALSE | FALSE |
| ESR1 | 1.547716428 | 7.46365E-21 | 0.138464960164135 | 0.782789691707011 | 1 | TRUE | FALSE | 1 | Hahn_only | 1.221 | 0.00000006681 | TRUE | TRUE |
| SNRNP35 | -0.10604381 | 0.045213702 | -0.0897581827405184 | 0.738158498864324 | -1 | TRUE | FALSE | 1 | Hahn_only | -0.009 | 0.9019 | TRUE | FALSE |
| NRIP2 | 0.75405851 | 0.000000134711 | 0.217001844519369 | 0.783419519014642 | 1 | TRUE | FALSE | 1 | Hahn_only | 0.326 | 0.0003989 | TRUE | TRUE |
| DLD | 0.12782702 | 0.033777015 | 0.0636429885846092 | 0.749917478385983 | 1 | TRUE | FALSE | 1 | Hahn_only | -0.205 | 0.0009524 | FALSE | TRUE |
| SAMD9L | 0.91408798 | 2.60478E-15 | 0.107472090626853 | 0.783874199741902 | 1 | TRUE | FALSE | 1 | Hahn_only | 1.246 | 0.00000002786 | TRUE | TRUE |
| GGH | -0.849547004 | 0.00000287732 | -0.303804093866306 | 0.783874199741902 | -1 | TRUE | FALSE | 1 | Hahn_only | | | | FALSE |
| IFT122 | -0.368302095 | 0.00000803673 | -0.075947429876788 | 0.783973824464494 | -1 | TRUE | FALSE | 1 | Hahn_only | -0.195 | 0.02082 | TRUE | TRUE |
| SP110 | 0.279013819 | 0.003036995 | 0.121707975964246 | 0.781012530048473 | 1 | TRUE | FALSE | 1 | Hahn_only | 0.764 | 0.0000007384 | TRUE | TRUE |
| STXBP5 | -0.529225834 | 1.31936E-13 | -0.0726867945352329 | 0.784068025217484 | -1 | TRUE | FALSE | 1 | Hahn_only | 0.041 | 0.4558 | FALSE | FALSE |
| DESI2 | -0.211101788 | 0.00000463362 | -0.0542473259925159 | 0.784228230701665 | -1 | TRUE | FALSE | 1 | Hahn_only | -0.015 | 0.8313 | TRUE | FALSE |
| NLE1 | 0.239780472 | 0.00173122 | 0.17025822846637 | 0.782789691707011 | 1 | TRUE | FALSE | 1 | Hahn_only | 0.073 | 0.741 | TRUE | FALSE |
| RASL11B | 1.529194425 | 4.73394E-17 | 0.29336011185579 | 0.784547385992723 | 1 | TRUE | FALSE | 1 | Hahn_only | | | | FALSE |
| UBTD2 | -0.17664204 | 0.0000310614 | -0.0729978013389471 | 0.784569146059526 | -1 | TRUE | FALSE | 1 | Hahn_only | -0.012 | 0.8913 | TRUE | FALSE |
| BNIP3L | -0.123969051 | 0.046034917 | -0.0775375658735533 | 0.738833326845641 | -1 | TRUE | FALSE | 1 | Hahn_only | -0.357 | 0.007196 | TRUE | TRUE |
| ZCCHC9 | 0.233148086 | 0.004803274 | 0.124261183598172 | 0.780288215712883 | 1 | TRUE | FALSE | 1 | Hahn_only | -0.063 | 0.6659 | FALSE | FALSE |
| SIRT7 | 0.224574428 | 0.009366186 | 0.146156325669084 | 0.77578316051634 | 1 | TRUE | FALSE | 1 | Hahn_only | -0.265 | 0.001015 | FALSE | TRUE |
| PLBD1-AS1 | -0.247478209 | 0.002220975 | -0.115592942364523 | 0.782954687371732 | -1 | TRUE | FALSE | 1 | Hahn_only | 0.154 | 0.3625 | FALSE | FALSE |
| CFH | -0.524873169 | 0.003714764 | -0.204670882989219 | 0.782145593842328 | -1 | TRUE | FALSE | 1 | Hahn_only | -0.187 | 0.4973 | TRUE | FALSE |
| PPIL3 | 0.275403457 | 0.008599006 | 0.108006157856447 | 0.777484789914323 | 1 | TRUE | FALSE | 1 | Hahn_only | 0.108 | 0.1111 | TRUE | FALSE |
| TCTEX1D1 | 0.464605607 | 0.003749242 | 0.237877328027784 | 0.782380752977845 | 1 | TRUE | FALSE | 1 | Hahn_only | 0.492 | 0.07861 | TRUE | FALSE |
| JRKL | 0.444608326 | 1.0822E-16 | 0.0795418552576225 | 0.786242977231138 | 1 | TRUE | FALSE | 1 | Hahn_only | 0.165 | 0.27 | TRUE | FALSE |
| ZNF275 | -0.208981897 | 0.0000492353 | -0.0842769947946853 | 0.786247548758631 | -1 | TRUE | FALSE | 1 | Hahn_only | -0.208 | 0.1723 | TRUE | FALSE |
| EPB41L3 | -0.455636207 | 0.002566378 | -0.15645083896906 | 0.783874199741902 | -1 | TRUE | FALSE | 1 | Hahn_only | -0.295 | 0.2285 | TRUE | FALSE |
| ZNF674 | 0.275764883 | 0.0000715593 | 0.135380535456639 | 0.786656886976274 | 1 | TRUE | FALSE | 1 | Hahn_only | 0.14 | 0.01866 | TRUE | TRUE |
| PARP9 | 0.224884527 | 0.015060782 | 0.116538980683465 | 0.771844990809349 | 1 | TRUE | FALSE | 1 | Hahn_only | 0.714 | 0.000009622 | TRUE | TRUE |
| CDH24 | 0.296417251 | 0.036143728 | 0.31897693335454 | 0.750909861600958 | 1 | TRUE | FALSE | 1 | Hahn_only | | | | FALSE |
| EIF4EBP1 | -1.002821496 | 1.93456E-27 | -0.146941220877131 | 0.787123651115309 | -1 | TRUE | FALSE | 1 | Hahn_only | -0.614 | 0.0007841 | TRUE | TRUE |
| NADK2 | 0.227646643 | 0.0000191407 | 0.059183016823977 | 0.78727009173684 | 1 | TRUE | FALSE | 1 | Hahn_only | 0.031 | 0.7385 | TRUE | FALSE |
| CRNDE | 0.64627035 | 0.00000000817788 | 0.274220474223258 | 0.78738985289757 | 1 | TRUE | FALSE | 1 | Hahn_only | 0.447 | 0.0237 | TRUE | TRUE |
| PAK1 | 0.54402569 | 0.007608123 | 0.160244065820128 | 0.77984074708231 | 1 | TRUE | FALSE | 1 | Hahn_only | 0.554 | 0.0003777 | TRUE | TRUE |
| HERC2 | -0.53710699 | 3.72518E-16 | -0.0368098201516022 | 0.787649435290682 | -1 | TRUE | FALSE | 1 | Hahn_only | -0.165 | 0.01792 | TRUE | TRUE |
| SSPN | 0.498205242 | 0.000000034989 | 0.1024413325343 | 0.787649435290682 | 1 | TRUE | FALSE | 1 | Hahn_only | 0.428 | 0.0003692 | TRUE | TRUE |
| ZNF563 | 0.338427293 | 0.0000875644 | 0.106007191537645 | 0.787649435290682 | 1 | TRUE | FALSE | 1 | Hahn_only | 0.144 | 0.1385 | TRUE | FALSE |
| NPR2 | -0.097322763 | 0.036152714 | -0.0980715585105142 | 0.75206910669183 | -1 | TRUE | FALSE | 1 | Hahn_only | 0.122 | 0.1968 | FALSE | FALSE |
| RNF220 | -0.154029302 | 0.0000281007 | -0.0544164049687545 | 0.788223011479552 | -1 | TRUE | FALSE | 1 | Hahn_only | 0.527 | 0.001441 | FALSE | TRUE |
| BBIP1 | -0.187700536 | 0.002025531 | -0.097464079658783 | 0.786247548758631 | -1 | TRUE | FALSE | 1 | Hahn_only | -0.102 | 0.1145 | TRUE | FALSE |
| NR4A2 | -1.830415936 | 4.78074E-10 | -0.505351742483911 | 0.788752704955679 | -1 | TRUE | FALSE | 1 | Hahn_only | -0.275 | 0.4524 | TRUE | FALSE |
| SIGMAR1 | -0.19033759 | 0.000043923 | -0.079506845049947 | 0.788752704955679 | -1 | TRUE | FALSE | 1 | Hahn_only | 0.012 | 0.9747 | FALSE | FALSE |
| CASTOR2 | -1.347069871 | 1.6243E-15 | -0.144048749595598 | 0.789172349833011 | -1 | TRUE | FALSE | 1 | Hahn_only | -0.182 | 0.03614 | TRUE | TRUE |
| MORN4 | 0.719141588 | 2.83906E-13 | 0.145621070498961 | 0.789172349833011 | 1 | TRUE | FALSE | 1 | Hahn_only | 0.275 | 0.06502 | TRUE | FALSE |
| RNASEH1 | -0.3964852 | 1.62026E-11 | -0.0598686069372791 | 0.789172349833011 | -1 | TRUE | FALSE | 1 | Hahn_only | -0.321 | 0.000008716 | TRUE | TRUE |
| IFIT1 | 0.862385569 | 1.70728E-11 | 0.13300414362546 | 0.789172349833011 | 1 | TRUE | FALSE | 1 | Hahn_only | 0.032 | 0.8806 | TRUE | FALSE |
| TMEM198 | -0.63650566 | 0.0000000284563 | -0.421892297892878 | 0.789172349833011 | -1 | TRUE | FALSE | 1 | Hahn_only | -0.297 | 0.1017 | TRUE | FALSE |
| EDEM2 | -0.412103936 | 0.0000000622827 | -0.103453789503536 | 0.789172349833011 | -1 | TRUE | FALSE | 1 | Hahn_only | -0.15 | 0.08055 | TRUE | FALSE |
| WDR20 | -0.159524655 | 0.0000121408 | -0.0562355675158924 | 0.789172349833011 | -1 | TRUE | FALSE | 1 | Hahn_only | -0.179 | 0.00007883 | TRUE | TRUE |
| AC068700.1 | -0.438465953 | 0.0000210385 | -0.103066051730225 | 0.789172349833011 | -1 | TRUE | FALSE | 1 | Hahn_only | 0.005 | 0.9846 | FALSE | FALSE |
| LDLR | -0.977752544 | 0.0000636613 | -0.168423559670513 | 0.789172349833011 | -1 | TRUE | FALSE | 1 | Hahn_only | -0.613 | 0.01756 | TRUE | TRUE |
| RBM26 | 0.132283348 | 0.003088887 | 0.0364026536129202 | 0.786247548758631 | 1 | TRUE | FALSE | 1 | Hahn_only | 0.095 | 0.06112 | TRUE | FALSE |
| KIF22 | 1.078719364 | 6.73578E-55 | 0.0874473792950999 | 0.789620704575882 | 1 | TRUE | FALSE | 1 | Hahn_only | 0.452 | 0.001873 | TRUE | TRUE |
| CSNK2A3 | -0.237347801 | 0.0000123836 | -0.18528880652602 | 0.789620704575882 | -1 | TRUE | FALSE | 1 | Hahn_only | | | | FALSE |
| C11orf49 | 0.239049711 | 0.0000259777 | 0.101157962030956 | 0.789630346407147 | 1 | TRUE | FALSE | 1 | Hahn_only | 0.014 | 0.8346 | TRUE | FALSE |
| NCOR2 | -0.442096392 | 1.71201E-11 | -0.0629854045246043 | 0.789754988441249 | -1 | TRUE | FALSE | 1 | Hahn_only | 0.072 | 0.3538 | FALSE | FALSE |
| MIR34AHG | 1.200763327 | 0.00000000118672 | 0.145937697765177 | 0.789754988441249 | 1 | TRUE | FALSE | 1 | Hahn_only | 0.346 | 0.05184 | TRUE | FALSE |

| gene | hahn_logFC | hahn_padj | meyer_logFC | meyer_FDR | direction | sig_hahn | sig_meyer | n_sig_bulk | sig_source | sc_logFC_pseudobulk | sc_adjP_pseudobulk | sc_same_direction | sc_sig_adjP_lt0.05 |
|---|---|---|---|---|---|---|---|---|---|---|---|---|---|
| LYAR | 0.202752539 | 0.047075777 | 0.166471545433586 | 0.74297550710387 | 1 | TRUE | FALSE | 1 | Hahn_only | 0.248 | 0.01378 | TRUE | TRUE |
| HSD11B1 | 0.483571616 | 0.044687254 | 0.335534009928577 | 0.74565493631242 | 1 | TRUE | FALSE | 1 | Hahn_only | 0.523 | 0.0003226 | TRUE | TRUE |
| OSR1 | -0.604552275 | 0.009772339 | -0.350726154862517 | 0.780840978653818 | -1 | TRUE | FALSE | 1 | Hahn_only | -0.922 | 0.06296 | TRUE | FALSE |
| CMTM8 | -0.283239533 | 0.001443001 | -0.175767415699354 | 0.789172349833011 | -1 | TRUE | FALSE | 1 | Hahn_only | -0.133 | 0.4128 | TRUE | FALSE |
| RPS12 | -0.124863675 | 0.023726346 | -0.0648890159805746 | 0.767170681703901 | -1 | TRUE | FALSE | 1 | Hahn_only | | | | FALSE |
| RHNO1 | 0.539535691 | 0.0000000130414 | 0.13254363075111 | 0.79097803476258 | 1 | TRUE | FALSE | 1 | Hahn_only | | | | FALSE |
| NRIP1 | -0.646613859 | 5.18897E-21 | -0.0615931666216189 | 0.791017852332372 | -1 | TRUE | FALSE | 1 | Hahn_only | -0.101 | 0.4372 | TRUE | FALSE |
| PKD2 | -0.218632669 | 0.0000648892 | -0.0826274059466248 | 0.79097803476258 | -1 | TRUE | FALSE | 1 | Hahn_only | -0.155 | 0.09486 | TRUE | FALSE |
| ZNF491 | 0.365101941 | 0.000109575 | 0.106602299114416 | 0.791017852332372 | 1 | TRUE | FALSE | 1 | Hahn_only | 0.243 | 0.02 | TRUE | TRUE |
| AGO1 | 0.10318818 | 0.034056411 | 0.0606718387219397 | 0.757089162472205 | 1 | TRUE | FALSE | 1 | Hahn_only | 0.227 | 0.0003262 | TRUE | TRUE |
| PRDM16 | -0.24786495 | 0.011176525 | -0.0678684150306458 | 0.780034271491035 | -1 | TRUE | FALSE | 1 | Hahn_only | -0.575 | 0.0004194 | TRUE | TRUE |
| HIRIP3 | 0.157078697 | 0.000584568 | 0.0761421222387137 | 0.790752311049151 | 1 | TRUE | FALSE | 1 | Hahn_only | 0.165 | 0.2043 | TRUE | FALSE |
| ACER2 | -0.421344486 | 0.001588707 | -0.15982751391176 | 0.789754988441249 | -1 | TRUE | FALSE | 1 | Hahn_only | -0.284 | 0.1686 | TRUE | FALSE |
| LYRM9 | 0.950151668 | 5.7812E-24 | 0.130483810670256 | 0.791415999628753 | 1 | TRUE | FALSE | 1 | Hahn_only | 0.487 | 0.001059 | TRUE | TRUE |
| ASPN | 0.784247376 | 0.0000106792 | 0.348726778736953 | 0.791785602772939 | 1 | TRUE | FALSE | 1 | Hahn_only | 0.794 | 0.001132 | TRUE | TRUE |
| PANK4 | -0.125412624 | 0.018975337 | -0.0611152940653272 | 0.772854815788232 | -1 | TRUE | FALSE | 1 | Hahn_only | -0.132 | 0.1274 | TRUE | FALSE |
| C12orf65 | 0.351015514 | 6.67786E-11 | 0.0802636084719621 | 0.791951046097656 | 1 | TRUE | FALSE | 1 | Hahn_only | 0.062 | 0.4963 | TRUE | FALSE |
| RGS9BP | -0.455358465 | 0.002769454 | -0.158174890865945 | 0.789575116268165 | -1 | TRUE | FALSE | 1 | Hahn_only | | | | FALSE |
| TMEM74B | 1.37501223 | 5.68474E-21 | 0.20980235603267 | 0.792365319518546 | 1 | TRUE | FALSE | 1 | Hahn_only | 1.047 | 0.000005487 | TRUE | TRUE |
| ASMTL-AS1 | 0.644183475 | 0.008838977 | 0.136027628615609 | 0.783973824464494 | 1 | TRUE | FALSE | 1 | Hahn_only | -0.223 | 0.1205 | FALSE | FALSE |
| CHD2 | -0.168602257 | 0.00169101 | -0.0347426973868064 | 0.791156290662508 | -1 | TRUE | FALSE | 1 | Hahn_only | -0.21 | 0.0002194 | TRUE | TRUE |
| C10orf25 | 0.942373726 | 3.02722E-22 | 0.238070700967678 | 0.793181066050398 | 1 | TRUE | FALSE | 1 | Hahn_only | -1.455 | 0.00001222 | FALSE | TRUE |
| AC083799.1 | -0.545362942 | 0.0000288435 | -0.188977132356695 | 0.794062461068289 | -1 | TRUE | FALSE | 1 | Hahn_only | | | | FALSE |
| CNOT3 | 0.111470185 | 0.033882566 | 0.0722538016477473 | 0.760528570645863 | 1 | TRUE | FALSE | 1 | Hahn_only | -0.022 | 0.842 | FALSE | FALSE |
| UCHL1 | 1.437326972 | 0.000000260947 | 0.412203174925551 | 0.795437919506179 | 1 | TRUE | FALSE | 1 | Hahn_only | | | | FALSE |
| SCAPER | -0.289601126 | 0.000000461564 | -0.051695694721486 | 0.795437919506179 | -1 | TRUE | FALSE | 1 | Hahn_only | -0.053 | 0.593 | TRUE | FALSE |
| C1QBP | 0.273879227 | 9.06822E-10 | 0.0632899407253908 | 0.795575755640703 | 1 | TRUE | FALSE | 1 | Hahn_only | | | | FALSE |
| PAQR7 | 0.534204985 | 0.00000000251025 | 0.188501862480137 | 0.795575755640703 | 1 | TRUE | FALSE | 1 | Hahn_only | 0.458 | 0.01781 | TRUE | TRUE |
| DGKZP1 | -0.20238286 | 0.007034996 | -0.211343944188426 | 0.788686781085797 | -1 | TRUE | FALSE | 1 | Hahn_only | | | | FALSE |
| PGAP3 | 0.322733714 | 0.00000191455 | 0.0914205338196426 | 0.79574218324536 | 1 | TRUE | FALSE | 1 | Hahn_only | 0.227 | 0.003911 | TRUE | TRUE |
| MDK | 1.578817324 | 1.62778E-37 | 0.212537267647483 | 0.795803751097542 | 1 | TRUE | FALSE | 1 | Hahn_only | | | | FALSE |
| SLC35C2 | 0.173398083 | 0.000430126 | 0.074393573129425 | 0.795437919506179 | 1 | TRUE | FALSE | 1 | Hahn_only | -0.153 | 0.005969 | FALSE | TRUE |
| DOCK3 | -0.370978923 | 0.0000695357 | -0.0943886203900976 | 0.796101618357132 | -1 | TRUE | FALSE | 1 | Hahn_only | -0.313 | 0.02311 | TRUE | TRUE |
| GRK6 | -0.254256159 | 0.000119683 | -0.0720107131238991 | 0.796101618357132 | -1 | TRUE | FALSE | 1 | Hahn_only | 0.175 | 0.093 | FALSE | FALSE |
| PSMB10 | 0.443187952 | 0.00000482141 | 0.194220275375691 | 0.796262462681692 | 1 | TRUE | FALSE | 1 | Hahn_only | 0.234 | 0.4154 | TRUE | FALSE |
| TRRAP | -0.209328674 | 0.001103876 | -0.0436649847352758 | 0.795437919506179 | -1 | TRUE | FALSE | 1 | Hahn_only | -0.018 | 0.7233 | TRUE | FALSE |
| KRT8 | -0.718956195 | 0.0000000347793 | -0.0965633756384666 | 0.796558465683401 | -1 | TRUE | FALSE | 1 | Hahn_only | 0.399 | 0.1134 | FALSE | FALSE |
| MX2 | 0.972270528 | 3.99777E-11 | 0.173046870563104 | 0.796892368390176 | 1 | TRUE | FALSE | 1 | Hahn_only | 0.664 | 0.0005246 | TRUE | TRUE |
| PLXDC2 | -0.278040838 | 0.007816154 | -0.133423502797693 | 0.789172349833011 | -1 | TRUE | FALSE | 1 | Hahn_only | 0.099 | 0.6714 | FALSE | FALSE |
| PALB2 | -0.176575435 | 0.001684135 | -0.0965573998843648 | 0.795437919506179 | -1 | TRUE | FALSE | 1 | Hahn_only | -0.151 | 0.02771 | TRUE | TRUE |
| FAM222A | -0.824280328 | 0.00000429495 | -0.190590094396647 | 0.797603835026035 | -1 | TRUE | FALSE | 1 | Hahn_only | -0.075 | 0.7955 | TRUE | FALSE |
| MLX | -0.331499556 | 0.0000000756617 | -0.072775777185018 | 0.797792029742141 | -1 | TRUE | FALSE | 1 | Hahn_only | -0.375 | 0.0003202 | TRUE | TRUE |
| PHF5A | -0.235292728 | 0.000000454031 | -0.0948129154181012 | 0.797919981545664 | -1 | TRUE | FALSE | 1 | Hahn_only | -0.145 | 0.2655 | TRUE | FALSE |
| RHOBTB2 | -0.358253615 | 0.00000868999 | -0.0677151753274012 | 0.797919981545664 | -1 | TRUE | FALSE | 1 | Hahn_only | -0.151 | 0.1751 | TRUE | FALSE |
| IPCEF1 | 0.913184159 | 0.00000270453 | 0.222803604978219 | 0.798007024536369 | 1 | TRUE | FALSE | 1 | Hahn_only | 0.023 | 0.9069 | TRUE | FALSE |
| MRGPRF | -0.583257266 | 0.000162336 | -0.225693129299864 | 0.79785850145935 | -1 | TRUE | FALSE | 1 | Hahn_only | -0.466 | 0.05468 | TRUE | FALSE |
| C22orf39 | 0.193048123 | 0.000343047 | 0.0814862091578421 | 0.797686650367616 | 1 | TRUE | FALSE | 1 | Hahn_only | | | | FALSE |
| TCP11L2 | -0.418334107 | 0.000708709 | -0.0969838722620338 | 0.797919981545664 | -1 | TRUE | FALSE | 1 | Hahn_only | 0.013 | 0.9418 | FALSE | FALSE |
| IFI27L2 | 0.505486969 | 0.0000557641 | 0.194065211764058 | 0.798817185799226 | 1 | TRUE | FALSE | 1 | Hahn_only | | | | FALSE |
| SGCG | 0.296093813 | 0.000110325 | 0.0717351561896173 | 0.798883295770761 | 1 | TRUE | FALSE | 1 | Hahn_only | 0.16 | 0.5279 | TRUE | FALSE |
| SMIM26 | 0.208351323 | 0.003130972 | 0.18498524427725 | 0.796101618357132 | 1 | TRUE | FALSE | 1 | Hahn_only | | | | FALSE |
| FLOT2 | -0.132007098 | 0.010840148 | -0.0534045187459725 | 0.788921797877259 | -1 | TRUE | FALSE | 1 | Hahn_only | 0.238 | 0.001458 | FALSE | TRUE |
| PIR | -0.370269661 | 0.00000562109 | -0.0987869125611848 | 0.799869423770325 | -1 | TRUE | FALSE | 1 | Hahn_only | -0.287 | 0.01893 | TRUE | TRUE |
| ETNK2 | -1.319735063 | 2.39157E-19 | -0.299597375105118 | 0.79989950962621 | -1 | TRUE | FALSE | 1 | Hahn_only | -0.394 | 0.07658 | TRUE | FALSE |
| FOXK2 | -0.475861086 | 3.20575E-17 | -0.0533159849183903 | 0.79989950962621 | -1 | TRUE | FALSE | 1 | Hahn_only | -0.324 | 0.000001407 | TRUE | TRUE |
| RAB8B | -0.539340474 | 0.0000000806451 | -0.0992951406837565 | 0.79989950962621 | -1 | TRUE | FALSE | 1 | Hahn_only | -0.403 | 0.005358 | TRUE | TRUE |

| gene | hahn_logFC | hahn_padj | meyer_logFC | meyer_FDR | direction | sig_hahn | sig_meyer | n_sig_bulk | sig_source | sc_logFC_pseudobulk | sc_adjP_pseudobulk | sc_same_direction | sc_sig_adjP_lt0.05 |
|---|---|---|---|---|---|---|---|---|---|---|---|---|---|
| PRDM5 | 0.331333311 | 0.0000071968 | 0.112612024146474 | 0.79989950962621 | 1 | TRUE | FALSE | 1 | Hahn_only | 0.404 | 0.000004064 | TRUE | TRUE |
| ZNF271P | -0.15915218 | 0.003847069 | -0.0658866828235516 | 0.796101618357132 | -1 | TRUE | FALSE | 1 | Hahn_only | | | | FALSE |
| SPATA20 | 0.588291507 | 0.0000000584141 | 0.112924702229805 | 0.800103966611058 | 1 | TRUE | FALSE | 1 | Hahn_only | 0.216 | 0.2595 | TRUE | FALSE |
| SNRPN | 0.301005025 | 0.00000106759 | 0.0991889010395797 | 0.800103966611058 | 1 | TRUE | FALSE | 1 | Hahn_only | 0.497 | 0.0124 | TRUE | TRUE |
| CREBRF | -0.227367193 | 0.035390082 | -0.0739688113833864 | 0.764912442311997 | -1 | TRUE | FALSE | 1 | Hahn_only | -0.002 | 0.9898 | TRUE | FALSE |
| TTC27 | -0.169322665 | 0.000612145 | -0.0612926248219924 | 0.800103966611058 | -1 | TRUE | FALSE | 1 | Hahn_only | 0.201 | 0.001452 | FALSE | TRUE |
| STAT2 | 0.485073864 | 0.00000000248317 | 0.0732741180981787 | 0.801118192621186 | 1 | TRUE | FALSE | 1 | Hahn_only | 0.144 | 0.1084 | TRUE | FALSE |
| PYGL | -0.450975721 | 0.00507876 | -0.166534554570264 | 0.796101618357132 | -1 | TRUE | FALSE | 1 | Hahn_only | -0.236 | 0.1571 | TRUE | FALSE |
| AC008443.1 | 0.50354898 | 0.001261222 | 0.150135005483316 | 0.800396998321998 | 1 | TRUE | FALSE | 1 | Hahn_only | -0.16 | 0.01063 | FALSE | TRUE |
| TBC1D5 | -0.268462259 | 0.0000000544164 | -0.0627042761774101 | 0.802567592020926 | -1 | TRUE | FALSE | 1 | Hahn_only | 0.083 | 0.1727 | FALSE | FALSE |
| AC103740.1 | 0.408337208 | 0.023165803 | 0.207199860402384 | 0.779480971654997 | 1 | TRUE | FALSE | 1 | Hahn_only | 0.032 | 0.8341 | TRUE | FALSE |
| LRRC8A | -1.1549757 | 1.93861E-68 | -0.0737003994900664 | 0.802899873611561 | -1 | TRUE | FALSE | 1 | Hahn_only | -0.571 | 0.00000005341 | TRUE | TRUE |
| PTPRG | -0.706255223 | 1.18198E-22 | -0.0612733880219267 | 0.803325541127885 | -1 | TRUE | FALSE | 1 | Hahn_only | -0.462 | 0.000001524 | TRUE | TRUE |
| THSD4 | 0.277835859 | 0.003161106 | 0.0587917695339433 | 0.800164449693097 | 1 | TRUE | FALSE | 1 | Hahn_only | 0.112 | 0.5251 | TRUE | FALSE |
| MT-ND4L | 0.300766234 | 0.000224646 | 0.100729561685765 | 0.803325541127885 | 1 | TRUE | FALSE | 1 | Hahn_only | | | | FALSE |
| XPC | 0.370069782 | 8.4261E-12 | 0.0497280439763207 | 0.803677205073996 | 1 | TRUE | FALSE | 1 | Hahn_only | -0.031 | 0.6896 | FALSE | FALSE |
| NDRG2 | -0.282631462 | 5.39766E-10 | -0.050426124548999 | 0.803677205073996 | -1 | TRUE | FALSE | 1 | Hahn_only | -0.486 | 0.000009893 | TRUE | TRUE |
| AC117489.1 | 0.697797843 | 0.00000000889412 | 0.127262071876865 | 0.803677205073996 | 1 | TRUE | FALSE | 1 | Hahn_only | | | | FALSE |
| B3GNTL1 | 0.517089204 | 0.0000000371039 | 0.126279460027105 | 0.803677205073996 | 1 | TRUE | FALSE | 1 | Hahn_only | 0.1 | 0.333 | TRUE | FALSE |
| CYB5RL | 0.451084642 | 0.000000372836 | 0.124422129022697 | 0.803677205073996 | 1 | TRUE | FALSE | 1 | Hahn_only | 0.447 | 0.004758 | TRUE | TRUE |
| DPP4 | -0.727607259 | 0.0000671461 | -0.12567204533123 | 0.803677205073996 | -1 | TRUE | FALSE | 1 | Hahn_only | -0.724 | 0.02453 | TRUE | TRUE |
| AC009163.7 | 0.951826565 | 7.73466E-15 | 0.152027487918068 | 0.804059967946909 | 1 | TRUE | FALSE | 1 | Hahn_only | 0.634 | 0.007232 | TRUE | TRUE |
| NUP153 | -0.265884173 | 0.00000433078 | -0.0415374136714857 | 0.804341192223146 | -1 | TRUE | FALSE | 1 | Hahn_only | -0.107 | 0.01315 | TRUE | TRUE |
| EDC4 | -0.261788319 | 0.000000907935 | -0.0634753598152034 | 0.804366937808576 | -1 | TRUE | FALSE | 1 | Hahn_only | -0.096 | 0.2779 | TRUE | FALSE |
| ZNF696 | 0.440944544 | 3.62343E-13 | 0.161282211679363 | 0.805088666077242 | 1 | TRUE | FALSE | 1 | Hahn_only | 0.049 | 0.7032 | TRUE | FALSE |
| F3 | 1.083954808 | 4.21179E-11 | 0.133336207374185 | 0.805088666077242 | 1 | TRUE | FALSE | 1 | Hahn_only | 0.336 | 0.2558 | TRUE | FALSE |
| ATPAF2 | 0.268518812 | 0.000000165045 | 0.0595802000431664 | 0.805101953954515 | 1 | TRUE | FALSE | 1 | Hahn_only | 0.031 | 0.6643 | TRUE | FALSE |
| ITGB3BP | -0.367029064 | 0.021198367 | -0.232060652353474 | 0.783973824464494 | -1 | TRUE | FALSE | 1 | Hahn_only | 0.488 | 0.00002554 | FALSE | TRUE |
| NAA35 | -0.113835097 | 0.013778668 | -0.0610241479230782 | 0.791439719216215 | -1 | TRUE | FALSE | 1 | Hahn_only | -0.02 | 0.6714 | TRUE | FALSE |
| PTPN12 | -0.402903584 | 3.12386E-17 | -0.0492676247178307 | 0.805531118570067 | -1 | TRUE | FALSE | 1 | Hahn_only | -0.158 | 0.1468 | TRUE | FALSE |
| DLG3 | -0.358745228 | 0.00000084862 | -0.0678673023216644 | 0.805531118570067 | -1 | TRUE | FALSE | 1 | Hahn_only | -0.013 | 0.9354 | TRUE | FALSE |
| SERTAD1 | -0.360433036 | 0.001535297 | -0.170283936212468 | 0.804136589359562 | -1 | TRUE | FALSE | 1 | Hahn_only | -0.285 | 0.3049 | TRUE | FALSE |
| RINT1 | -0.167693231 | 0.00000143685 | -0.0640381702940463 | 0.805718462738274 | -1 | TRUE | FALSE | 1 | Hahn_only | -0.121 | 0.05883 | TRUE | FALSE |
| MBTPS1 | -0.399882535 | 1.97195E-11 | -0.0549226148686485 | 0.805800214885751 | -1 | TRUE | FALSE | 1 | Hahn_only | -0.169 | 0.07492 | TRUE | FALSE |
| SCUBE2 | 1.319406985 | 2.01474E-10 | 0.185882639631819 | 0.805852883297183 | 1 | TRUE | FALSE | 1 | Hahn_only | 0.652 | 0.0001096 | TRUE | TRUE |
| CCND2 | 0.366995482 | 0.0000039432 | 0.10386363601676 | 0.805852883297183 | 1 | TRUE | FALSE | 1 | Hahn_only | 0.291 | 0.003243 | TRUE | TRUE |
| PRIM2 | -0.221568928 | 0.002110919 | -0.120105134358021 | 0.803751214406231 | -1 | TRUE | FALSE | 1 | Hahn_only | 0.015 | 0.8237 | FALSE | FALSE |
| C1orf52 | 0.115948693 | 0.019658198 | 0.0717099507353004 | 0.786980519529769 | 1 | TRUE | FALSE | 1 | Hahn_only | 0.108 | 0.08398 | TRUE | FALSE |
| ADAP2 | -0.281041294 | 0.00892841 | -0.0993177813508772 | 0.79785850145935 | -1 | TRUE | FALSE | 1 | Hahn_only | 0.44 | 0.006431 | FALSE | TRUE |
| LNP1 | 0.31978174 | 0.001066133 | 0.117494143227057 | 0.805900114825901 | 1 | TRUE | FALSE | 1 | Hahn_only | 0.488 | 0.001651 | TRUE | TRUE |
| ETFA | 0.128417519 | 0.018043138 | 0.0622807715888074 | 0.789172349833011 | 1 | TRUE | FALSE | 1 | Hahn_only | -0.294 | 0.0002147 | FALSE | TRUE |
| ZNF286A | 0.159911489 | 0.043973886 | 0.201388278710915 | 0.763580028151352 | 1 | TRUE | FALSE | 1 | Hahn_only | 0.119 | 0.08347 | TRUE | FALSE |
| KTI12 | -0.14585767 | 0.028399532 | -0.174064115849085 | 0.779480971654997 | -1 | TRUE | FALSE | 1 | Hahn_only | | | | FALSE |
| PLEC | -0.191016284 | 0.010710006 | -0.0551784743211381 | 0.797308162396154 | -1 | TRUE | FALSE | 1 | Hahn_only | -0.018 | 0.8781 | TRUE | FALSE |
| PPP2R5D | -0.350927988 | 1.04346E-15 | -0.0536376666074034 | 0.808232981814453 | -1 | TRUE | FALSE | 1 | Hahn_only | -0.103 | 0.08493 | TRUE | FALSE |
| PTRH2 | -0.328692411 | 0.000000136526 | -0.116534253070162 | 0.808232981814453 | -1 | TRUE | FALSE | 1 | Hahn_only | -0.26 | 0.000002152 | TRUE | TRUE |
| FURIN | -0.798554601 | 3.12405E-45 | -0.0715891381113446 | 0.808304849289043 | -1 | TRUE | FALSE | 1 | Hahn_only | -0.659 | 0.002066 | TRUE | TRUE |
| POLR3C | -0.227191214 | 0.0000285149 | -0.0754323524088518 | 0.808450453109634 | -1 | TRUE | FALSE | 1 | Hahn_only | -0.175 | 0.002442 | TRUE | TRUE |
| KIF24 | 0.351225852 | 0.005253913 | 0.212008053295697 | 0.803265498524523 | 1 | TRUE | FALSE | 1 | Hahn_only | -0.206 | 0.1215 | FALSE | FALSE |
| DUSP14 | 0.202517968 | 0.008766871 | 0.123154697192353 | 0.800006238024805 | 1 | TRUE | FALSE | 1 | Hahn_only | 0.077 | 0.6065 | TRUE | FALSE |
| PELP1 | 0.115370702 | 0.011040366 | 0.0521868711168636 | 0.79785850145935 | 1 | TRUE | FALSE | 1 | Hahn_only | 0.004 | 0.9668 | TRUE | FALSE |
| SMAD5 | -0.192396047 | 0.00156234 | -0.0487147897592954 | 0.807955964998075 | -1 | TRUE | FALSE | 1 | Hahn_only | -0.023 | 0.7364 | TRUE | FALSE |
| FXR2 | -0.399460474 | 9.36453E-15 | -0.0440801129763205 | 0.809793129656062 | -1 | TRUE | FALSE | 1 | Hahn_only | -0.354 | 0.001515 | TRUE | TRUE |
| SPATA2 | -0.358295358 | 2.30818E-11 | -0.0817583492493476 | 0.809793129656062 | -1 | TRUE | FALSE | 1 | Hahn_only | -0.099 | 0.5316 | TRUE | FALSE |
| AP002761.4 | -0.651050455 | 0.0000000208017 | -0.139299962991382 | 0.809793129656062 | -1 | TRUE | FALSE | 1 | Hahn_only | | | | FALSE |
| FARP2 | -0.259185815 | 0.0000000993844 | -0.0584087617914491 | 0.810045180600227 | -1 | TRUE | FALSE | 1 | Hahn_only | -0.071 | 0.2047 | TRUE | FALSE |

| gene | hahn_logFC | hahn_padj | meyer_logFC | meyer_FDR | direction | sig_hahn | sig_meyer | n_sig_bulk | sig_source | sc_logFC_pseudobulk | sc_adjP_pseudobulk | sc_same_direction | sc_sig_adjP_lt0.05 |
|---|---|---|---|---|---|---|---|---|---|---|---|---|---|
| MKS1 | 0.612106923 | 4.92274E-26 | 0.106326137352255 | 0.810382791565348 | 1 | TRUE | FALSE | 1 | Hahn_only | 0.448 | 0.0001531 | TRUE | TRUE |
| OSBPL7 | 0.859680399 | 7.75069E-14 | 0.111291483799162 | 0.810382791565348 | 1 | TRUE | FALSE | 1 | Hahn_only | 0.344 | 0.02296 | TRUE | TRUE |
| YWHAZ | -0.195481448 | 0.0001316 | -0.0443084810655141 | 0.810356922720511 | -1 | TRUE | FALSE | 1 | Hahn_only | 0.161 | 0.07109 | FALSE | FALSE |
| NR4A1 | -1.889396679 | 1.90345E-14 | -0.36508298856146 | 0.810608427621614 | -1 | TRUE | FALSE | 1 | Hahn_only | -0.679 | 0.2619 | TRUE | FALSE |
| STMN1 | 0.359231597 | 0.005300108 | 0.128973090996842 | 0.805852883297183 | 1 | TRUE | FALSE | 1 | Hahn_only | | | | FALSE |
| KIF1A | 0.646793587 | 0.015275053 | 0.414661027105156 | 0.796101618357132 | 1 | TRUE | FALSE | 1 | Hahn_only | | | | FALSE |
| CHL1 | -0.635054477 | 0.032114749 | -0.309758129759527 | 0.779480971654997 | -1 | TRUE | FALSE | 1 | Hahn_only | -0.25 | 0.5048 | TRUE | FALSE |
| KCTD17 | 0.263290095 | 0.046397999 | 0.254371574405009 | 0.765700163633148 | 1 | TRUE | FALSE | 1 | Hahn_only | 0.963 | 0.006022 | TRUE | TRUE |
| BTG3 | -0.710318245 | 7.3199E-12 | -0.161626028133687 | 0.812490166810572 | -1 | TRUE | FALSE | 1 | Hahn_only | -0.466 | 0.0005587 | TRUE | TRUE |
| TIGD2 | 0.248023171 | 0.007343032 | 0.133039235537872 | 0.805643371084541 | 1 | TRUE | FALSE | 1 | Hahn_only | | | | FALSE |
| SF3B1 | -0.127013584 | 0.0000351424 | -0.0295974522254134 | 0.813007295967591 | -1 | TRUE | FALSE | 1 | Hahn_only | 0.063 | 0.4729 | FALSE | FALSE |
| PSMC5 | -0.283733899 | 3.48918E-11 | -0.0552555008347019 | 0.813220233997964 | -1 | TRUE | FALSE | 1 | Hahn_only | -1.448 | 0.00003515 | TRUE | TRUE |
| GALK2 | -0.214996459 | 0.00000632899 | -0.053202890952539 | 0.813511367799283 | -1 | TRUE | FALSE | 1 | Hahn_only | 0.108 | 0.04735 | FALSE | TRUE |
| ABHD18 | 0.359864852 | 0.038370431 | 0.254420517084731 | 0.775351760631994 | 1 | TRUE | FALSE | 1 | Hahn_only | 0.086 | 0.7215 | TRUE | FALSE |
| CLN8 | -0.298889061 | 0.000000335563 | -0.0660263822662681 | 0.813809919793616 | -1 | TRUE | FALSE | 1 | Hahn_only | -0.045 | 0.6351 | TRUE | FALSE |
| HNRNPH3 | 0.126783956 | 0.024844032 | 0.0552017394922248 | 0.789172349833011 | 1 | TRUE | FALSE | 1 | Hahn_only | -0.22 | 0.005598 | FALSE | TRUE |
| HYAL2 | -1.192610718 | 7.7055E-32 | -0.137069123272585 | 0.814152637033612 | -1 | TRUE | FALSE | 1 | Hahn_only | -0.904 | 0.000111 | TRUE | TRUE |
| MCM8 | -0.506489119 | 3.07352E-26 | -0.0693542465735788 | 0.814152637033612 | -1 | TRUE | FALSE | 1 | Hahn_only | -0.102 | 0.2401 | TRUE | FALSE |
| SUN2 | -1.143803114 | 1.7946E-130 | -0.0516730859270499 | 0.814152637033612 | -1 | TRUE | FALSE | 1 | Hahn_only | -1.052 | 3.847E-10 | TRUE | TRUE |
| CPT1A | -0.575869206 | 0.00000000437554 | -0.108117717818349 | 0.814233348827445 | -1 | TRUE | FALSE | 1 | Hahn_only | -0.104 | 0.328 | TRUE | FALSE |
| MIEF2 | 0.277536136 | 0.000320511 | 0.0759936472026391 | 0.814152637033612 | 1 | TRUE | FALSE | 1 | Hahn_only | 0.079 | 0.667 | TRUE | FALSE |
| KIAA0319L | 0.143392291 | 0.031171482 | 0.0608279697369019 | 0.783699146051643 | 1 | TRUE | FALSE | 1 | Hahn_only | 0.271 | 0.0000618 | TRUE | TRUE |
| PRRG4 | -1.456185985 | 2.2107E-12 | -0.270453077664191 | 0.815284443858877 | -1 | TRUE | FALSE | 1 | Hahn_only | -0.724 | 0.006114 | TRUE | TRUE |
| PRPF4B | -0.296441203 | 9.81457E-14 | -0.0353569909512207 | 0.815417642095458 | -1 | TRUE | FALSE | 1 | Hahn_only | -0.21 | 0.00001095 | TRUE | TRUE |
| IVNS1ABP | 0.33775434 | 0.00019018 | 0.0738318210735492 | 0.815284443858877 | 1 | TRUE | FALSE | 1 | Hahn_only | -0.026 | 0.8378 | FALSE | FALSE |
| TFB1M | 0.314505807 | 0.00000388837 | 0.0623916637030203 | 0.815799130161136 | 1 | TRUE | FALSE | 1 | Hahn_only | 0.324 | 0.0007385 | TRUE | TRUE |
| NEDD1 | -0.125123059 | 0.020710275 | -0.0619215994309642 | 0.795437919506179 | -1 | TRUE | FALSE | 1 | Hahn_only | 0.092 | 0.2313 | FALSE | FALSE |
| C9orf16 | 0.199615484 | 0.04146186 | 0.158042955215672 | 0.774798742593628 | 1 | TRUE | FALSE | 1 | Hahn_only | -0.707 | 0.006424 | FALSE | TRUE |
| UBAP1 | -0.247890999 | 0.00000000745095 | -0.0458901811320744 | 0.816273235693274 | -1 | TRUE | FALSE | 1 | Hahn_only | -0.259 | 0.0002518 | TRUE | TRUE |
| LINC02210 | 0.177843915 | 0.027102491 | 0.139407812217792 | 0.789172349833011 | 1 | TRUE | FALSE | 1 | Hahn_only | | | | FALSE |
| CEP112 | -0.239291671 | 0.0000341673 | -0.0471621396655942 | 0.816273235693274 | -1 | TRUE | FALSE | 1 | Hahn_only | 0.497 | 0.00000001951 | FALSE | TRUE |
| RPP25 | -0.376385878 | 0.003324147 | -0.218063227988683 | 0.813007295967591 | -1 | TRUE | FALSE | 1 | Hahn_only | | | | FALSE |
| ZNRF3 | -0.513757946 | 1.73413E-13 | -0.0668843995511943 | 0.816567204101658 | -1 | TRUE | FALSE | 1 | Hahn_only | -0.169 | 0.04093 | TRUE | TRUE |
| UBL5 | 0.173537685 | 0.002820909 | 0.0848122550436345 | 0.813809919793616 | 1 | TRUE | FALSE | 1 | Hahn_only | | | | FALSE |
| MRC1 | -1.705344437 | 1.63054E-21 | -0.141291680334499 | 0.816670964788601 | -1 | TRUE | FALSE | 1 | Hahn_only | -1.105 | 0.0000004627 | TRUE | TRUE |
| MANEA | -0.822591073 | 3.71004E-26 | -0.0941019732460987 | 0.816756308283481 | -1 | TRUE | FALSE | 1 | Hahn_only | -0.624 | 0.0004381 | TRUE | TRUE |
| LYST | -0.172438473 | 0.030874701 | -0.073321200253289 | 0.786247548758631 | -1 | TRUE | FALSE | 1 | Hahn_only | 0.072 | 0.428 | FALSE | FALSE |
| DUSP8 | -0.360989585 | 0.028229588 | -0.175603875929048 | 0.789172349833011 | -1 | TRUE | FALSE | 1 | Hahn_only | -0.283 | 0.3198 | TRUE | FALSE |
| PARD3 | -0.515429386 | 1.04361E-20 | -0.042612764446374 | 0.81775333013814 | -1 | TRUE | FALSE | 1 | Hahn_only | -0.077 | 0.3325 | TRUE | FALSE |
| DBNL | -0.230838592 | 0.00000187403 | -0.0577888390279088 | 0.81775333013814 | -1 | TRUE | FALSE | 1 | Hahn_only | -0.196 | 0.003315 | TRUE | TRUE |
| LPCAT2 | -0.300146153 | 0.003182527 | -0.0969359114643659 | 0.814592215250131 | -1 | TRUE | FALSE | 1 | Hahn_only | -0.196 | 0.2487 | TRUE | FALSE |
| RAI1 | -0.260804091 | 0.000505642 | -0.0650199546307156 | 0.817631910978528 | -1 | TRUE | FALSE | 1 | Hahn_only | 0.02 | 0.7927 | FALSE | FALSE |
| GPRIN3 | -0.348062695 | 0.001057997 | -0.0716693155312753 | 0.817631910978528 | -1 | TRUE | FALSE | 1 | Hahn_only | -0.058 | 0.6612 | TRUE | FALSE |
| CYTH4 | 0.656000168 | 0.006362792 | 0.153044257074585 | 0.812330939667169 | 1 | TRUE | FALSE | 1 | Hahn_only | 0.451 | 0.03998 | TRUE | TRUE |
| AL118558.3 | 1.017875372 | 2.82448E-13 | 0.133688705583737 | 0.818718204750945 | 1 | TRUE | FALSE | 1 | Hahn_only | | | | FALSE |
| AKT3 | -0.52998401 | 4.28212E-12 | -0.0639746971890706 | 0.818718204750945 | -1 | TRUE | FALSE | 1 | Hahn_only | -0.223 | 0.1203 | TRUE | FALSE |
| FUNDC1 | 0.368464725 | 6.44034E-12 | 0.0773768517543584 | 0.818718204750945 | 1 | TRUE | FALSE | 1 | Hahn_only | 0.029 | 0.9064 | TRUE | FALSE |
| TMEM11 | -0.354560662 | 2.68916E-10 | -0.0618520048480469 | 0.818718204750945 | -1 | TRUE | FALSE | 1 | Hahn_only | -0.138 | 0.1243 | TRUE | FALSE |
| S100A1 | 0.507217791 | 0.0000000577857 | 0.0508020748871466 | 0.818718204750945 | 1 | TRUE | FALSE | 1 | Hahn_only | | | | FALSE |
| SOD1 | 0.127474566 | 0.002820909 | 0.0456760521375093 | 0.815944436112612 | 1 | TRUE | FALSE | 1 | Hahn_only | -0.168 | 0.3692 | FALSE | FALSE |
| MTO1 | -0.173683342 | 0.00011867 | -0.0562587707887198 | 0.818718204750945 | -1 | TRUE | FALSE | 1 | Hahn_only | 0.116 | 0.05527 | FALSE | FALSE |
| VPS8 | 0.1696529 | 0.009845769 | 0.0751586628052354 | 0.809058017852444 | 1 | TRUE | FALSE | 1 | Hahn_only | 0.146 | 0.1517 | TRUE | FALSE |
| RUVBL1 | 0.213262139 | 0.000207124 | 0.0715655341952756 | 0.818718204750945 | 1 | TRUE | FALSE | 1 | Hahn_only | -0.235 | 0.00199 | FALSE | TRUE |
| FAM114A1 | -0.352095047 | 0.00000260194 | -0.107139872322731 | 0.819116289009538 | -1 | TRUE | FALSE | 1 | Hahn_only | 0.087 | 0.562 | FALSE | FALSE |
| ADH5 | 0.15644084 | 0.006190751 | 0.0484125891090558 | 0.813005893947912 | 1 | TRUE | FALSE | 1 | Hahn_only | -0.221 | 0.05747 | FALSE | FALSE |
| AC016747.1 | 0.497289945 | 0.00000002245 | 0.160277105542614 | 0.819609977692456 | 1 | TRUE | FALSE | 1 | Hahn_only | 0.196 | 0.3535 | TRUE | FALSE |

| gene | hahn_logFC | hahn_padj | meyer_logFC | meyer_FDR | direction | sig_hahn | sig_meyer | n_sig_bulk | sig_source | sc_logFC_pseudobulk | sc_adjP_pseudobulk | sc_same_direction | sc_sig_adjP_lt0.05 |
|---|---|---|---|---|---|---|---|---|---|---|---|---|---|
| PSMC3 | -0.20690131 | 0.0000530619 | -0.0498321683977355 | 0.819584104701335 | -1 | TRUE | FALSE | 1 | Hahn_only | -0.708 | 0.000002635 | TRUE | TRUE |
| B2M | 0.199153079 | 0.010082253 | 0.063667872733127 | 0.809668363120638 | 1 | TRUE | FALSE | 1 | Hahn_only | 0.824 | 0.00006597 | TRUE | TRUE |
| ARSG | 0.22371981 | 0.033771568 | 0.155792611260575 | 0.786193386873234 | 1 | TRUE | FALSE | 1 | Hahn_only | 0.272 | 0.00621 | TRUE | TRUE |
| DLG5 | -0.3600274 | 0.000000375659 | -0.0661568782493974 | 0.820076948490806 | -1 | TRUE | FALSE | 1 | Hahn_only | -0.193 | 0.01112 | TRUE | TRUE |
| ZNF319 | 0.126505428 | 0.016418828 | 0.0870403530804233 | 0.803677205073996 | 1 | TRUE | FALSE | 1 | Hahn_only | | | | FALSE |
| C1QTNF9 | 1.801333093 | 2.93245E-18 | 0.188548885636554 | 0.82028802327193 | 1 | TRUE | FALSE | 1 | Hahn_only | 1.627 | 0.000001586 | TRUE | TRUE |
| DSEL | -0.487546434 | 0.00000120057 | -0.106827018071986 | 0.820592283237243 | -1 | TRUE | FALSE | 1 | Hahn_only | -0.446 | 0.03271 | TRUE | TRUE |
| RNF26 | -0.387261375 | 0.0000000262208 | -0.110251578992999 | 0.82107627801386 | -1 | TRUE | FALSE | 1 | Hahn_only | | | | FALSE |
| CXCL2 | -2.220478558 | 7.085E-16 | -0.379495713013785 | 0.821375325522091 | -1 | TRUE | FALSE | 1 | Hahn_only | -0.674 | 0.09355 | TRUE | FALSE |
| MLXIP | -0.273996258 | 0.0000881829 | -0.0548828460315238 | 0.821375325522091 | -1 | TRUE | FALSE | 1 | Hahn_only | -0.094 | 0.4275 | TRUE | FALSE |
| COQ10A | -0.583771197 | 5.34781E-13 | -0.0669651040854731 | 0.821611737904466 | -1 | TRUE | FALSE | 1 | Hahn_only | -0.771 | 0.00168 | TRUE | TRUE |
| MRPL45 | 0.192105975 | 0.0000561547 | 0.0515028296123128 | 0.821611737904466 | 1 | TRUE | FALSE | 1 | Hahn_only | 0.04 | 0.602 | TRUE | FALSE |
| CHID1 | 0.145983208 | 0.001240623 | 0.064185314656521 | 0.820609611735064 | 1 | TRUE | FALSE | 1 | Hahn_only | 0.184 | 0.04577 | TRUE | TRUE |
| AL109615.3 | 1.419486592 | 2.55155E-25 | 0.315601722962704 | 0.821908328488741 | 1 | TRUE | FALSE | 1 | Hahn_only | 0.987 | 0.0002649 | TRUE | TRUE |
| ACVR1B | -0.189415726 | 0.00062418 | -0.0705206862705255 | 0.821375325522091 | -1 | TRUE | FALSE | 1 | Hahn_only | -0.271 | 0.003454 | TRUE | TRUE |
| LINC00847 | 0.487388037 | 1.23588E-17 | 0.110072706341271 | 0.822015296843694 | 1 | TRUE | FALSE | 1 | Hahn_only | -0.251 | 0.0429 | FALSE | TRUE |
| SLC39A1 | -0.580511639 | 2.82825E-39 | -0.0763109165048405 | 0.822015296843694 | -1 | TRUE | FALSE | 1 | Hahn_only | -0.721 | 0.04316 | TRUE | TRUE |
| ZHX3 | -0.536424809 | 3.50893E-26 | -0.0522417000828366 | 0.822015296843694 | -1 | TRUE | FALSE | 1 | Hahn_only | -0.181 | 0.0236 | TRUE | TRUE |
| SYTL4 | -0.842861325 | 2.22501E-13 | -0.0977228927335178 | 0.822015296843694 | -1 | TRUE | FALSE | 1 | Hahn_only | -0.973 | 0.000000171 | TRUE | TRUE |
| CYP11A1 | 1.189148918 | 0.00000000272298 | 0.211635341033985 | 0.822015296843694 | 1 | TRUE | FALSE | 1 | Hahn_only | 0.754 | 0.008141 | TRUE | TRUE |
| TUBA1C | -0.743507757 | 0.000000657119 | -0.13056964722892 | 0.822015296843694 | -1 | TRUE | FALSE | 1 | Hahn_only | 0.313 | 0.000222 | FALSE | TRUE |
| Z95115.1 | 0.368075308 | 0.000488936 | 0.167307784621972 | 0.822015296843694 | 1 | TRUE | FALSE | 1 | Hahn_only | | | | FALSE |
| RBM10 | 0.153312663 | 0.000400745 | 0.0579287087966082 | 0.822343278980043 | 1 | TRUE | FALSE | 1 | Hahn_only | -0.201 | 0.0006006 | FALSE | TRUE |
| XRCC5 | -0.179282036 | 0.000000282177 | -0.031383728698324 | 0.82274801988632 | -1 | TRUE | FALSE | 1 | Hahn_only | -0.056 | 0.3248 | TRUE | FALSE |
| GNA11 | -0.209935673 | 0.0000000698894 | -0.0425591526586635 | 0.823073595993188 | -1 | TRUE | FALSE | 1 | Hahn_only | -0.063 | 0.541 | TRUE | FALSE |
| CMPK1 | -0.239841353 | 0.00000682241 | -0.0376252464953296 | 0.823126439421629 | -1 | TRUE | FALSE | 1 | Hahn_only | -0.133 | 0.03758 | TRUE | TRUE |
| CLU | 0.523035657 | 0.0000717271 | 0.149870600072041 | 0.823065820615492 | 1 | TRUE | FALSE | 1 | Hahn_only | 1.278 | 0.004871 | TRUE | TRUE |
| NONO | -0.100832225 | 0.001211973 | -0.040888234521401 | 0.822015296843694 | -1 | TRUE | FALSE | 1 | Hahn_only | -0.458 | 0.0000001599 | TRUE | TRUE |
| SESN2 | 0.167157539 | 0.048147716 | 0.16289571086295 | 0.77537317135064 | 1 | TRUE | FALSE | 1 | Hahn_only | -0.019 | 0.8636 | FALSE | FALSE |
| SNHG11 | 0.387119185 | 0.0000059987 | 0.331385901748813 | 0.823518807937711 | 1 | TRUE | FALSE | 1 | Hahn_only | -0.174 | 0.3252 | FALSE | FALSE |
| TNNI3K | 0.750787446 | 3.06974E-12 | 0.117095145840807 | 0.823830634671421 | 1 | TRUE | FALSE | 1 | Hahn_only | 0.508 | 0.04294 | TRUE | TRUE |
| ENG | -0.670128316 | 4.28455E-11 | -0.0874082251477847 | 0.823830634671421 | -1 | TRUE | FALSE | 1 | Hahn_only | -0.36 | 0.06422 | TRUE | FALSE |
| EBP | -0.409769554 | 0.00000000497782 | -0.0948634496722365 | 0.823830634671421 | -1 | TRUE | FALSE | 1 | Hahn_only | -0.421 | 0.01029 | TRUE | TRUE |
| CHCHD5 | 0.424336961 | 0.00000303653 | 0.125034023100921 | 0.824091946416892 | 1 | TRUE | FALSE | 1 | Hahn_only | 0.003 | 0.9945 | TRUE | FALSE |
| AC004803.1 | 0.214251119 | 0.003265102 | 0.0898181306189545 | 0.820938391934404 | 1 | TRUE | FALSE | 1 | Hahn_only | | | | FALSE |
| GLUD1 | -0.154213746 | 0.002055452 | -0.0469741054931757 | 0.822772335871998 | -1 | TRUE | FALSE | 1 | Hahn_only | -0.258 | 0.001448 | TRUE | TRUE |
| HNRNPK | -0.06231993 | 0.025024398 | -0.0355619436304136 | 0.799915167040486 | -1 | TRUE | FALSE | 1 | Hahn_only | -0.249 | 0.02848 | TRUE | TRUE |
| PCBD2 | 0.183252967 | 0.000406607 | 0.0536902712350721 | 0.824544172940634 | 1 | TRUE | FALSE | 1 | Hahn_only | -0.176 | 0.02748 | FALSE | TRUE |
| RNF43 | -0.752546703 | 0.000464345 | -0.0774308802228901 | 0.824490017383344 | -1 | TRUE | FALSE | 1 | Hahn_only | -0.202 | 0.511 | TRUE | FALSE |
| DAXX | -0.185367782 | 0.000163827 | -0.0529254731634728 | 0.82500504542332 | -1 | TRUE | FALSE | 1 | Hahn_only | -0.261 | 0.1065 | TRUE | FALSE |
| USP25 | -0.513611808 | 5.41405E-22 | -0.0382749995974167 | 0.825814625067675 | -1 | TRUE | FALSE | 1 | Hahn_only | -0.107 | 0.08722 | TRUE | FALSE |
| RAB32 | -0.437998536 | 0.0000855971 | -0.292504452613122 | 0.826070631225951 | -1 | TRUE | FALSE | 1 | Hahn_only | 0.087 | 0.6419 | FALSE | FALSE |
| RSU1 | -0.217228635 | 0.000446507 | -0.0705799860754808 | 0.826070631225951 | -1 | TRUE | FALSE | 1 | Hahn_only | 0.033 | 0.6947 | FALSE | FALSE |
| SHISA6 | -0.663044637 | 0.0000232246 | -0.192093475136902 | 0.826543694535439 | -1 | TRUE | FALSE | 1 | Hahn_only | -0.155 | 0.4288 | TRUE | FALSE |
| BTN2A1 | 0.137521852 | 0.000475595 | 0.0673315343665656 | 0.826177278588887 | 1 | TRUE | FALSE | 1 | Hahn_only | 0.306 | 0.01021 | TRUE | TRUE |
| HDAC3 | 0.219468787 | 2.07766E-10 | 0.0477053568887352 | 0.826954415624132 | 1 | TRUE | FALSE | 1 | Hahn_only | -0.002 | 0.9814 | FALSE | FALSE |
| ZNF253 | 0.24777534 | 0.0000705467 | 0.0644960239074245 | 0.826954415624132 | 1 | TRUE | FALSE | 1 | Hahn_only | 0.087 | 0.3007 | TRUE | FALSE |
| MCM9 | -0.184679682 | 0.001225603 | -0.0548273465247529 | 0.826070631225951 | -1 | TRUE | FALSE | 1 | Hahn_only | -0.115 | 0.005863 | TRUE | TRUE |
| TMX1 | -0.593341043 | 1.67716E-24 | -0.0573362102378864 | 0.827351939547722 | -1 | TRUE | FALSE | 1 | Hahn_only | -0.026 | 0.8457 | TRUE | FALSE |
| DENND3 | -0.782819092 | 4.17439E-13 | -0.0821246524960924 | 0.827404546415356 | -1 | TRUE | FALSE | 1 | Hahn_only | -0.662 | 0.000002892 | TRUE | TRUE |
| SLC50A1 | 0.266294752 | 0.000114186 | 0.129649247866855 | 0.827351939547722 | 1 | TRUE | FALSE | 1 | Hahn_only | 0.109 | 0.2843 | TRUE | FALSE |
| TBRG1 | -0.198922628 | 0.0000000583666 | -0.0475572048002779 | 0.827580458958576 | -1 | TRUE | FALSE | 1 | Hahn_only | -0.278 | 0.00002861 | TRUE | TRUE |
| MAST3 | 0.220074915 | 0.035859587 | 0.102211109473329 | 0.791785602772939 | 1 | TRUE | FALSE | 1 | Hahn_only | -0.025 | 0.85 | FALSE | FALSE |
| CLPB | -0.306140979 | 0.0000000182628 | -0.0614581630077317 | 0.827657225903546 | -1 | TRUE | FALSE | 1 | Hahn_only | -0.056 | 0.5018 | TRUE | FALSE |
| TIMM29 | 0.247488071 | 0.00000610428 | 0.0892879762206766 | 0.827680673338277 | 1 | TRUE | FALSE | 1 | Hahn_only | -0.157 | 0.1636 | FALSE | FALSE |
| IRX3 | 0.501375609 | 0.00000780308 | 0.186420947102105 | 0.827680673338277 | 1 | TRUE | FALSE | 1 | Hahn_only | 0.234 | 0.2128 | TRUE | FALSE |

| gene | hahn_logFC | hahn_padj | meyer_logFC | meyer_FDR | direction | sig_hahn | sig_meyer | n_sig_bulk | sig_source | sc_logFC_pseudobulk | sc_adjP_pseudobulk | sc_same_direction | sc_sig_adjP_lt0.05 |
|---|---|---|---|---|---|---|---|---|---|---|---|---|---|
| RHEBP2 | -0.301823618 | 0.0000449652 | -0.386187010196547 | 0.827653177820868 | -1 | TRUE | FALSE | 1 | Hahn_only | | | | FALSE |
| ERGIC1 | -0.454064235 | 4.05845E-35 | -0.039523457686053 | 0.827897139105049 | -1 | TRUE | FALSE | 1 | Hahn_only | -0.043 | 0.5197 | TRUE | FALSE |
| ANKFY1 | -0.251943098 | 0.000000836754 | -0.0399560119517368 | 0.827897139105049 | -1 | TRUE | FALSE | 1 | Hahn_only | -0.141 | 0.00962 | TRUE | TRUE |
| AKTIP | -0.502116379 | 3.35319E-23 | -0.0607570854295939 | 0.827926025981037 | -1 | TRUE | FALSE | 1 | Hahn_only | 0.097 | 0.22 | FALSE | FALSE |
| EFEMP2 | 0.347443944 | 1.64969E-12 | 0.0590115517681494 | 0.827926025981037 | 1 | TRUE | FALSE | 1 | Hahn_only | 0.307 | 0.1111 | TRUE | FALSE |
| BIVM | 0.264830131 | 0.0000324902 | 0.0597036056336456 | 0.827926025981037 | 1 | TRUE | FALSE | 1 | Hahn_only | -0.021 | 0.7668 | FALSE | FALSE |
| DSG2 | -0.267381165 | 0.000445376 | -0.0505692957892668 | 0.827680673338277 | -1 | TRUE | FALSE | 1 | Hahn_only | 0.038 | 0.8438 | FALSE | FALSE |
| ARF3 | -0.213236749 | 0.00000224701 | -0.0648313244343714 | 0.828334188087925 | -1 | TRUE | FALSE | 1 | Hahn_only | -0.167 | 0.1196 | TRUE | FALSE |
| ENPP5 | 0.55694892 | 0.0000108066 | 0.0992436040108534 | 0.828334188087925 | 1 | TRUE | FALSE | 1 | Hahn_only | 0.186 | 0.3582 | TRUE | FALSE |
| RAMP1 | -0.582274486 | 0.0000117601 | -0.127268097492724 | 0.828334188087925 | -1 | TRUE | FALSE | 1 | Hahn_only | -0.263 | 0.136 | TRUE | FALSE |
| WDR55 | -0.193842801 | 0.0000143205 | -0.0518783697607695 | 0.828334188087925 | -1 | TRUE | FALSE | 1 | Hahn_only | -0.191 | 0.02035 | TRUE | TRUE |
| PTPRU | -0.794999929 | 3.27241E-11 | -0.113766257278181 | 0.828500801465637 | -1 | TRUE | FALSE | 1 | Hahn_only | -0.248 | 0.05452 | TRUE | FALSE |
| SEC24C | -0.135486753 | 0.00000119236 | -0.0394014405040206 | 0.82850184144428 | -1 | TRUE | FALSE | 1 | Hahn_only | -0.167 | 0.0092 | TRUE | TRUE |
| DNAJC8 | -0.136464721 | 0.0000179461 | -0.047861973747241 | 0.828500801465637 | -1 | TRUE | FALSE | 1 | Hahn_only | -0.163 | 0.005706 | TRUE | TRUE |
| LASP1 | -0.378162012 | 0.000000967672 | -0.060459000560588 | 0.82877426805478 | -1 | TRUE | FALSE | 1 | Hahn_only | -0.073 | 0.6037 | TRUE | FALSE |
| PKN3 | -0.277053245 | 0.001010638 | -0.0832967116089805 | 0.827897139105049 | -1 | TRUE | FALSE | 1 | Hahn_only | -0.088 | 0.6658 | TRUE | FALSE |
| PSEN1 | -0.181265974 | 0.0000000726399 | -0.0480504767383486 | 0.828913068517359 | -1 | TRUE | FALSE | 1 | Hahn_only | -0.156 | 0.004399 | TRUE | TRUE |
| KMT2D | -0.383565337 | 0.00000153916 | -0.0400821785762413 | 0.828963526865999 | -1 | TRUE | FALSE | 1 | Hahn_only | -0.145 | 0.01017 | TRUE | TRUE |
| NIT1 | 0.258488049 | 1.991E-12 | 0.0656208597835293 | 0.828996523018562 | 1 | TRUE | FALSE | 1 | Hahn_only | -0.149 | 0.02753 | FALSE | TRUE |
| RPL12 | -0.133526343 | 0.017222751 | -0.0577933841765017 | 0.81183081075475 | -1 | TRUE | FALSE | 1 | Hahn_only | | | | FALSE |
| SRPRB | -0.212235581 | 0.002462896 | -0.0966105312374629 | 0.826650531193453 | -1 | TRUE | FALSE | 1 | Hahn_only | -0.626 | 0.007725 | TRUE | TRUE |
| DCUN1D5 | -0.187471052 | 0.000186934 | -0.0864483533056451 | 0.828996523018562 | -1 | TRUE | FALSE | 1 | Hahn_only | -0.116 | 0.0566 | TRUE | FALSE |
| SRCIN1 | 1.339593573 | 2.97474E-10 | 0.378837679104989 | 0.829201122068655 | 1 | TRUE | FALSE | 1 | Hahn_only | 0.948 | 0.0132 | TRUE | TRUE |
| ZFP36 | -1.949307753 | 3.50118E-19 | -0.256240375960543 | 0.829208646199253 | -1 | TRUE | FALSE | 1 | Hahn_only | -0.98 | 0.01068 | TRUE | TRUE |
| GPR180 | -0.307324557 | 0.00093322 | -0.096607425445775 | 0.828334188087925 | -1 | TRUE | FALSE | 1 | Hahn_only | -0.301 | 0.01586 | TRUE | TRUE |
| TALDO1 | -0.175514703 | 0.001459323 | -0.0422577740856896 | 0.827897139105049 | -1 | TRUE | FALSE | 1 | Hahn_only | -0.482 | 0.0000000904 | TRUE | TRUE |
| UBXN2A | -0.12264506 | 0.033804656 | -0.0495622500249662 | 0.795575755640703 | -1 | TRUE | FALSE | 1 | Hahn_only | 0.18 | 0.0003008 | FALSE | TRUE |
| ELMO1 | -0.880757191 | 2.03633E-26 | -0.063589909864573 | 0.829437955988685 | -1 | TRUE | FALSE | 1 | Hahn_only | -0.151 | 0.328 | TRUE | FALSE |
| MID1 | 0.972742901 | 1.7413E-10 | 0.106476518290113 | 0.829437955988685 | 1 | TRUE | FALSE | 1 | Hahn_only | 1.474 | 0.0000003356 | TRUE | TRUE |
| FMNL1 | 0.482767309 | 0.000915472 | 0.106852099231689 | 0.828529655711885 | 1 | TRUE | FALSE | 1 | Hahn_only | -0.095 | 0.5441 | FALSE | FALSE |
| INTS1 | -0.231008399 | 0.00000946438 | -0.0502665832882957 | 0.829437955988685 | -1 | TRUE | FALSE | 1 | Hahn_only | -0.043 | 0.5595 | TRUE | FALSE |
| RBM12B | 0.256723667 | 0.001324099 | 0.0451388756483401 | 0.828200805608407 | 1 | TRUE | FALSE | 1 | Hahn_only | -0.014 | 0.8651 | FALSE | FALSE |
| MT1E | -0.277545333 | 0.041826361 | -0.198587374441493 | 0.78774710687863 | -1 | TRUE | FALSE | 1 | Hahn_only | | | | FALSE |
| LINC00467 | 0.665181893 | 6.42547E-13 | 0.123878074862178 | 0.829775457803972 | 1 | TRUE | FALSE | 1 | Hahn_only | 0.363 | 0.01015 | TRUE | TRUE |
| RHOD | -0.772709998 | 9.21762E-10 | -0.103409882721371 | 0.830112445789548 | -1 | TRUE | FALSE | 1 | Hahn_only | -0.391 | 0.0252 | TRUE | TRUE |
| ZFAND5 | -0.202905673 | 0.00244092 | -0.0462734710470444 | 0.827897139105049 | -1 | TRUE | FALSE | 1 | Hahn_only | -0.972 | 0.00001222 | TRUE | TRUE |
| ACAA1 | 0.128692946 | 0.03058206 | 0.0525621412228177 | 0.800207240509238 | 1 | TRUE | FALSE | 1 | Hahn_only | -0.156 | 0.07867 | FALSE | FALSE |
| CLUH | -0.153671629 | 0.009334294 | -0.0517746325755616 | 0.821611737904466 | -1 | TRUE | FALSE | 1 | Hahn_only | -0.372 | 0.008904 | TRUE | TRUE |
| CDC23 | 0.175505347 | 0.000000254048 | 0.0484550965549164 | 0.831036722491821 | 1 | TRUE | FALSE | 1 | Hahn_only | 0.036 | 0.6571 | TRUE | FALSE |
| MTERF1 | 0.253682936 | 0.0000333535 | 0.0749899182177405 | 0.831036722491821 | 1 | TRUE | FALSE | 1 | Hahn_only | 0.147 | 0.03792 | TRUE | TRUE |
| GADD45A | 0.465963677 | 0.0000373451 | 0.0913093460372643 | 0.831036722491821 | 1 | TRUE | FALSE | 1 | Hahn_only | -0.106 | 0.8098 | FALSE | FALSE |
| LITAF | -0.379579766 | 0.00972141 | -0.111263391188919 | 0.821486127715652 | -1 | TRUE | FALSE | 1 | Hahn_only | -0.265 | 0.08301 | TRUE | FALSE |
| AL355596.1 | 0.857240969 | 0.00000192323 | 0.1178458363124 | 0.831435528488865 | 1 | TRUE | FALSE | 1 | Hahn_only | 0.514 | 0.04316 | TRUE | TRUE |
| GPR162 | 0.392467061 | 0.001908857 | 0.172326439481107 | 0.829552837637232 | 1 | TRUE | FALSE | 1 | Hahn_only | 0.147 | 0.3407 | TRUE | FALSE |
| ZBTB26 | 0.296226855 | 0.00000151727 | 0.0897700497243499 | 0.831482158251551 | 1 | TRUE | FALSE | 1 | Hahn_only | 0.097 | 0.1821 | TRUE | FALSE |
| P2RY8 | 0.514330905 | 0.008756108 | 0.204292287705396 | 0.822766948753749 | 1 | TRUE | FALSE | 1 | Hahn_only | 0.729 | 0.005016 | TRUE | TRUE |
| ZNF518A | 0.280589212 | 0.000237527 | 0.0470950697078129 | 0.831482158251551 | 1 | TRUE | FALSE | 1 | Hahn_only | 0.454 | 0.00000001367 | TRUE | TRUE |
| GABRE | 1.181870164 | 8.09609E-11 | 0.126579291457209 | 0.831765277452193 | 1 | TRUE | FALSE | 1 | Hahn_only | 0.621 | 0.005093 | TRUE | TRUE |
| DNAJC30 | 0.594408967 | 1.02844E-15 | 0.079133678310471 | 0.831912376345308 | 1 | TRUE | FALSE | 1 | Hahn_only | -0.076 | 0.5128 | FALSE | FALSE |
| FHL5 | -1.053105017 | 0.00000000382915 | -0.118530881819388 | 0.832101671611208 | -1 | TRUE | FALSE | 1 | Hahn_only | -0.691 | 0.009973 | TRUE | TRUE |
| ADGRF5 | -0.956817837 | 1.88096E-30 | -0.068023144508523 | 0.832228586109959 | -1 | TRUE | FALSE | 1 | Hahn_only | -0.114 | 0.6432 | TRUE | FALSE |
| AC053503.5 | -1.173847248 | 0.0000000230179 | -0.458000219687057 | 0.832610794315832 | -1 | TRUE | FALSE | 1 | Hahn_only | | | | FALSE |
| GGTA1P | 0.7092166 | 0.017885787 | 0.245539423928757 | 0.815003271265384 | 1 | TRUE | FALSE | 1 | Hahn_only | | | | FALSE |
| UBXN7 | -0.175013997 | 0.017369192 | -0.044839230040565 | 0.815750749792267 | -1 | TRUE | FALSE | 1 | Hahn_only | -0.052 | 0.4595 | TRUE | FALSE |
| RFWD3 | -0.214908389 | 0.000317769 | -0.0950468119831434 | 0.832834635050118 | -1 | TRUE | FALSE | 1 | Hahn_only | -0.151 | 0.0808 | TRUE | FALSE |
| EARS2 | 0.286910839 | 0.000221227 | 0.0698053708668104 | 0.833141618926933 | 1 | TRUE | FALSE | 1 | Hahn_only | -0.077 | 0.5256 | FALSE | FALSE |

| gene | hahn_logFC | hahn_padj | meyer_logFC | meyer_FDR | direction | sig_hahn | sig_meyer | n_sig_bulk | sig_source | sc_logFC_pseudobulk | sc_adjP_pseudobulk | sc_same_direction | sc_sig_adjP_lt0.05 |
|---|---|---|---|---|---|---|---|---|---|---|---|---|---|
| ITPR2 | -0.419093516 | 0.00000000387427 | -0.0447323507962039 | 0.833580838229507 | -1 | TRUE | FALSE | 1 | Hahn_only | 0.137 | 0.1806 | FALSE | FALSE |
| AC020659.1 | 0.828474615 | 0.00000055364 | 0.103729553114405 | 0.83369835612287 | 1 | TRUE | FALSE | 1 | Hahn_only | 0.099 | 0.7239 | TRUE | FALSE |
| WDR37 | 0.094662125 | 0.04790581 | 0.0410802220355691 | 0.786247548758631 | 1 | TRUE | FALSE | 1 | Hahn_only | -0.018 | 0.8162 | FALSE | FALSE |
| ACTB | -0.515186008 | 0.000000633571 | -0.0977429571848749 | 0.834248472464351 | -1 | TRUE | FALSE | 1 | Hahn_only | -0.243 | 0.418 | TRUE | FALSE |
| SECISBP2 | -0.118625793 | 0.008234178 | -0.0444039117211292 | 0.826070631225951 | -1 | TRUE | FALSE | 1 | Hahn_only | -0.108 | 0.05456 | TRUE | FALSE |
| WDR91 | 0.173423048 | 0.012309148 | 0.0773960239433055 | 0.822015296843694 | 1 | TRUE | FALSE | 1 | Hahn_only | -0.127 | 0.2392 | FALSE | FALSE |
| LINGO1 | 0.635185226 | 0.00000370281 | 0.211582118963814 | 0.834458731558206 | 1 | TRUE | FALSE | 1 | Hahn_only | | | | FALSE |
| KCNJ2-AS1 | 0.330457593 | 0.00095852 | 0.124573886405117 | 0.833580838229507 | 1 | TRUE | FALSE | 1 | Hahn_only | | | | FALSE |
| CTNNBL1 | -0.108234299 | 0.031059054 | -0.0662724095680979 | 0.803677205073996 | -1 | TRUE | FALSE | 1 | Hahn_only | -0.001 | 0.9942 | TRUE | FALSE |
| FGF1 | 0.300927249 | 0.000356375 | 0.0732010664125806 | 0.834717654124784 | 1 | TRUE | FALSE | 1 | Hahn_only | 0.652 | 0.00002643 | TRUE | TRUE |
| NFATC3 | -0.138454892 | 0.002617026 | -0.0429705081151507 | 0.832516338539024 | -1 | TRUE | FALSE | 1 | Hahn_only | 0.164 | 0.003492 | FALSE | TRUE |
| ALG14 | 0.171925548 | 0.048422993 | 0.149290504269391 | 0.786980519529769 | 1 | TRUE | FALSE | 1 | Hahn_only | 0.153 | 0.02627 | TRUE | TRUE |
| RPL23AP82 | 0.529743073 | 0.000000388464 | 0.131433310150005 | 0.835476878722684 | 1 | TRUE | FALSE | 1 | Hahn_only | | | | FALSE |
| NR1D1 | -0.459443163 | 0.014831558 | -0.163727160116005 | 0.820861590435672 | -1 | TRUE | FALSE | 1 | Hahn_only | -1.358 | 0.0005629 | TRUE | TRUE |
| MPND | 0.299624725 | 0.00000137286 | 0.0727260399739691 | 0.835859485240394 | 1 | TRUE | FALSE | 1 | Hahn_only | 0.087 | 0.4633 | TRUE | FALSE |
| HERC6 | 0.441963364 | 0.00000929546 | 0.108147120503775 | 0.835859485240394 | 1 | TRUE | FALSE | 1 | Hahn_only | 1.045 | 0.00000006578 | TRUE | TRUE |
| FAM160A2 | 0.22529068 | 0.00000235946 | 0.0579920139326201 | 0.835908548664634 | 1 | TRUE | FALSE | 1 | Hahn_only | 0.1 | 0.1636 | TRUE | FALSE |
| ADAM22 | 0.585891555 | 0.00000321675 | 0.0833813505213021 | 0.836180755893552 | 1 | TRUE | FALSE | 1 | Hahn_only | 0.61 | 0.00003487 | TRUE | TRUE |
| CCDC184 | -1.182034594 | 9.02289E-17 | -0.340165624543244 | 0.836236695336265 | -1 | TRUE | FALSE | 1 | Hahn_only | | | | FALSE |
| PJA1 | 0.294129023 | 5.07152E-13 | 0.0561008618030731 | 0.836236695336265 | 1 | TRUE | FALSE | 1 | Hahn_only | | | | FALSE |
| SOS1 | -0.487743755 | 1.70833E-11 | -0.04586701434206 | 0.836236695336265 | -1 | TRUE | FALSE | 1 | Hahn_only | -0.082 | 0.1516 | TRUE | FALSE |
| POGZ | 0.39041304 | 3.79093E-11 | 0.0320340966623925 | 0.836236695336265 | 1 | TRUE | FALSE | 1 | Hahn_only | 0.333 | 0.00000001423 | TRUE | TRUE |
| THSD7A | -0.312437238 | 0.047330658 | -0.139613677890427 | 0.789172349833011 | -1 | TRUE | FALSE | 1 | Hahn_only | 0.598 | 0.0009663 | FALSE | TRUE |
| BRMS1 | -0.524223984 | 5.94148E-19 | -0.0733441761800246 | 0.836860305968405 | -1 | TRUE | FALSE | 1 | Hahn_only | -0.346 | 0.06265 | TRUE | FALSE |
| ARAF | -0.236079741 | 0.0000000107362 | -0.041235002027721 | 0.836860305968405 | -1 | TRUE | FALSE | 1 | Hahn_only | -0.326 | 0.003559 | TRUE | TRUE |
| USP20 | 0.151114111 | 0.000324907 | 0.0714059369984109 | 0.837248596023891 | 1 | TRUE | FALSE | 1 | Hahn_only | -0.033 | 0.6292 | FALSE | FALSE |
| MAN2A2 | -0.298636108 | 0.001902491 | -0.0535828782065386 | 0.836236695336265 | -1 | TRUE | FALSE | 1 | Hahn_only | -0.335 | 0.001216 | TRUE | TRUE |
| TCEA1 | -0.258849185 | 7.44748E-12 | -0.0411440844793801 | 0.838535016965947 | -1 | TRUE | FALSE | 1 | Hahn_only | -0.123 | 0.01393 | TRUE | TRUE |
| FMR1 | -0.111829748 | 0.024321555 | -0.0462649364971572 | 0.814425231565574 | -1 | TRUE | FALSE | 1 | Hahn_only | 0.014 | 0.8782 | FALSE | FALSE |
| NUP160 | -0.186075873 | 0.0000871537 | -0.0487731854942508 | 0.838741531656121 | -1 | TRUE | FALSE | 1 | Hahn_only | 0.142 | 0.001961 | FALSE | TRUE |
| KCTD5 | 0.151282299 | 0.000129224 | 0.0754376003317276 | 0.838933332101658 | 1 | TRUE | FALSE | 1 | Hahn_only | -0.205 | 0.01113 | FALSE | TRUE |
| PWWP2B | -0.174663781 | 0.02905828 | -0.0802153391858724 | 0.810045180600227 | -1 | TRUE | FALSE | 1 | Hahn_only | -0.398 | 0.004352 | TRUE | TRUE |
| TMEM208 | -0.21661398 | 0.00335463 | -0.122106728975613 | 0.835971795073587 | -1 | TRUE | FALSE | 1 | Hahn_only | -0.751 | 0.001334 | TRUE | TRUE |
| RNF144B | -1.24133009 | 1.13105E-36 | -0.0985988904782781 | 0.83939155355181 | -1 | TRUE | FALSE | 1 | Hahn_only | -0.339 | 0.04287 | TRUE | TRUE |
| RPSA | -0.344797911 | 0.000000353122 | -0.0621433999718541 | 0.83939155355181 | -1 | TRUE | FALSE | 1 | Hahn_only | | | | FALSE |
| MAP3K5 | -0.292625718 | 0.000654168 | -0.043624068428704 | 0.838932836149919 | -1 | TRUE | FALSE | 1 | Hahn_only | -0.015 | 0.904 | TRUE | FALSE |
| CCDC88B | 0.473471643 | 0.000728157 | 0.124216566335494 | 0.838948105497718 | 1 | TRUE | FALSE | 1 | Hahn_only | 0.17 | 0.4121 | TRUE | FALSE |
| IER3 | 0.632299054 | 0.013701934 | 0.251480422831335 | 0.826070631225951 | 1 | TRUE | FALSE | 1 | Hahn_only | 0.539 | 0.1919 | TRUE | FALSE |
| ZNF610 | 0.803767663 | 4.65234E-16 | 0.0952461175546409 | 0.840007166120513 | 1 | TRUE | FALSE | 1 | Hahn_only | 0.645 | 0.00001965 | TRUE | TRUE |
| AGBL5 | 0.271805281 | 0.00000921381 | 0.0996194308596249 | 0.840149427901315 | 1 | TRUE | FALSE | 1 | Hahn_only | 0.031 | 0.6661 | TRUE | FALSE |
| MAD2L2 | -0.2655846 | 0.000495296 | -0.109491670340527 | 0.839768182549175 | -1 | TRUE | FALSE | 1 | Hahn_only | | | | FALSE |
| WDR33 | -0.093671844 | 0.012417179 | -0.0379791869464849 | 0.828014705408138 | -1 | TRUE | FALSE | 1 | Hahn_only | -0.098 | 0.03271 | TRUE | TRUE |
| EBAG9 | -0.147516058 | 0.004742684 | -0.0647580163565566 | 0.835859485240394 | -1 | TRUE | FALSE | 1 | Hahn_only | 0.081 | 0.3292 | FALSE | FALSE |
| ZCCHC3 | 0.173584204 | 0.000110496 | 0.0861854030305857 | 0.840645208385056 | 1 | TRUE | FALSE | 1 | Hahn_only | -0.192 | 0.6924 | FALSE | FALSE |
| NFIC | -0.557885647 | 3.35284E-23 | -0.0510988869220155 | 0.841181051130893 | -1 | TRUE | FALSE | 1 | Hahn_only | -0.52 | 0.00000004123 | TRUE | TRUE |
| CALCOCO1 | -0.212412277 | 0.0000410184 | -0.0352719847082998 | 0.841181051130893 | -1 | TRUE | FALSE | 1 | Hahn_only | -0.271 | 0.001398 | TRUE | TRUE |
| AHNAK2 | -0.95551483 | 0.00000154872 | -0.296506753934543 | 0.841291514108443 | -1 | TRUE | FALSE | 1 | Hahn_only | 0.149 | 0.5978 | FALSE | FALSE |
| TMEM140 | -0.453834315 | 0.006903394 | -0.113394724309042 | 0.834401429069217 | -1 | TRUE | FALSE | 1 | Hahn_only | -0.134 | 0.2924 | TRUE | FALSE |
| JCAD | -0.227360797 | 0.014521327 | -0.066438096501165 | 0.826831741367453 | -1 | TRUE | FALSE | 1 | Hahn_only | 0.366 | 0.06032 | FALSE | FALSE |
| PLCD1 | 0.36226768 | 0.00000000657955 | 0.0864712683130582 | 0.841440533355728 | 1 | TRUE | FALSE | 1 | Hahn_only | 0.16 | 0.154 | TRUE | FALSE |
| AMZ2P1 | 0.330970537 | 0.0000000294026 | 0.0688794143092642 | 0.841440533355728 | 1 | TRUE | FALSE | 1 | Hahn_only | | | | FALSE |
| RTL8B | -0.283227855 | 0.0000255502 | -0.0991424991791355 | 0.8416402933382 | -1 | TRUE | FALSE | 1 | Hahn_only | | | | FALSE |
| GPR1 | 0.422533948 | 0.023927254 | 0.362905290522261 | 0.81775333013814 | 1 | TRUE | FALSE | 1 | Hahn_only | 0.935 | 0.00007711 | TRUE | TRUE |
| MT-TA | -1.298647394 | 0.0000104083 | -0.307198852225241 | 0.842388870582105 | -1 | TRUE | FALSE | 1 | Hahn_only | | | | FALSE |
| TMEM178B | -0.415376153 | 0.009928702 | -0.112180945683484 | 0.832516338539024 | -1 | TRUE | FALSE | 1 | Hahn_only | -0.729 | 0.003391 | TRUE | TRUE |
| SH3BP2 | -0.465372501 | 0.00000301625 | -0.0528197428513178 | 0.84253897750968 | -1 | TRUE | FALSE | 1 | Hahn_only | -0.107 | 0.551 | TRUE | FALSE |

| gene | hahn_logFC | hahn_padj | meyer_logFC | meyer_FDR | direction | sig_hahn | sig_meyer | n_sig_bulk | sig_source | sc_logFC_pseudobulk | sc_adjP_pseudobulk | sc_same_direction | sc_sig_adjP_lt0.05 |
|---|---|---|---|---|---|---|---|---|---|---|---|---|---|
| ADRA2B | -0.354629237 | 0.042179752 | -0.178724473065781 | 0.800385901991045 | -1 | TRUE | FALSE | 1 | Hahn_only | -0.498 | 0.03828 | TRUE | TRUE |
| SPARCL1 | -1.062565217 | 2.45816E-35 | -0.0564317891859822 | 0.842674282103517 | -1 | TRUE | FALSE | 1 | Hahn_only | -0.878 | 0.000001694 | TRUE | TRUE |
| C1RL | -0.795681364 | 4.66379E-13 | -0.132250688843181 | 0.842674282103517 | -1 | TRUE | FALSE | 1 | Hahn_only | -0.664 | 0.00001434 | TRUE | TRUE |
| PLEKHA7 | 0.772157385 | 0.0000253253 | 0.137610069169887 | 0.842674282103517 | 1 | TRUE | FALSE | 1 | Hahn_only | 0.523 | 0.003691 | TRUE | TRUE |
| GAB3 | 0.359886375 | 0.0000463007 | 0.0818555678436346 | 0.842674282103517 | 1 | TRUE | FALSE | 1 | Hahn_only | 0.12 | 0.3979 | TRUE | FALSE |
| PCOLCE2 | 0.350426761 | 0.003981305 | 0.10053309944338 | 0.838741531656121 | 1 | TRUE | FALSE | 1 | Hahn_only | -0.08 | 0.7819 | FALSE | FALSE |
| SYS1 | -0.319891033 | 0.000000170356 | -0.0679317645751508 | 0.843062512114794 | -1 | TRUE | FALSE | 1 | Hahn_only | -0.211 | 0.08249 | TRUE | FALSE |
| EIF4BP7 | -0.196904538 | 0.040070765 | -0.154326340416915 | 0.803677205073996 | -1 | TRUE | FALSE | 1 | Hahn_only | | | | FALSE |
| SPOUT1 | 0.152003659 | 0.011847709 | 0.0846024131467153 | 0.832004654954416 | 1 | TRUE | FALSE | 1 | Hahn_only | 0.013 | 0.918 | TRUE | FALSE |
| PHIP | -0.338899563 | 0.000033557 | -0.0415778447683099 | 0.844199270863912 | -1 | TRUE | FALSE | 1 | Hahn_only | 0.103 | 0.03216 | FALSE | TRUE |
| CEP19 | 0.38456104 | 0.001956233 | 0.201466113499983 | 0.842389906802332 | 1 | TRUE | FALSE | 1 | Hahn_only | 0.921 | 0.00007674 | TRUE | TRUE |
| HACE1 | -0.101955035 | 0.046823193 | -0.0793241322671041 | 0.797701361544053 | -1 | TRUE | FALSE | 1 | Hahn_only | 0.217 | 0.002066 | FALSE | TRUE |
| AL442125.1 | 0.457158337 | 0.002153971 | 0.104699998454198 | 0.842389906802332 | 1 | TRUE | FALSE | 1 | Hahn_only | | | | FALSE |
| PRDX3 | 0.114058762 | 0.031728718 | 0.0456120463313884 | 0.813005893947912 | 1 | TRUE | FALSE | 1 | Hahn_only | -0.407 | 0.03436 | FALSE | TRUE |
| GMEB1 | -0.369552605 | 5.09413E-13 | -0.0666570501456874 | 0.845008954332136 | -1 | TRUE | FALSE | 1 | Hahn_only | -0.231 | 0.01572 | TRUE | TRUE |
| PSMD7 | -0.18923965 | 0.00000161611 | -0.0607864804850459 | 0.845597823566522 | -1 | TRUE | FALSE | 1 | Hahn_only | -0.454 | 0.000003814 | TRUE | TRUE |
| CXXC4 | 0.530905879 | 0.000258305 | 0.0932474390294893 | 0.845470756798396 | 1 | TRUE | FALSE | 1 | Hahn_only | 0.65 | 0.00578 | TRUE | TRUE |
| LSM4 | 0.170094334 | 0.000918245 | 0.0511387573869667 | 0.8451145466794 | 1 | TRUE | FALSE | 1 | Hahn_only | -0.125 | 0.4451 | FALSE | FALSE |
| PCNT | -1.930362519 | 3.75718E-67 | -0.0707977155480186 | 0.846334191712136 | -1 | TRUE | FALSE | 1 | Hahn_only | -1.071 | 3.121E-10 | TRUE | TRUE |
| APBB3 | 0.923898496 | 1.90571E-13 | 0.104103678537516 | 0.846736629245546 | 1 | TRUE | FALSE | 1 | Hahn_only | 0.344 | 0.02057 | TRUE | TRUE |
| IDNK | 0.552030917 | 0.0000000886971 | 0.117379723002414 | 0.846736629245546 | 1 | TRUE | FALSE | 1 | Hahn_only | 0.218 | 0.0219 | TRUE | TRUE |
| AC097522.1 | 0.912110251 | 0.0000343382 | 0.168974262969796 | 0.846736629245546 | 1 | TRUE | FALSE | 1 | Hahn_only | | | | FALSE |
| MTX2 | 0.176808513 | 0.00010645 | 0.043465966264596 | 0.846736629245546 | 1 | TRUE | FALSE | 1 | Hahn_only | -0.002 | 0.9876 | FALSE | FALSE |
| SLC4A2 | -0.357602144 | 0.0000000986275 | -0.0637991782163285 | 0.8469201857334 | -1 | TRUE | FALSE | 1 | Hahn_only | -0.281 | 0.006756 | TRUE | TRUE |
| RPL22L1 | -0.415580128 | 0.0000199765 | -0.109088381894632 | 0.8469201857334 | -1 | TRUE | FALSE | 1 | Hahn_only | | | | FALSE |
| KDM3A | -0.188405889 | 0.00207653 | -0.0365278465127772 | 0.845008954332136 | -1 | TRUE | FALSE | 1 | Hahn_only | -0.075 | 0.2878 | TRUE | FALSE |
| SOD3 | 0.523461533 | 0.000602976 | 0.086511624637703 | 0.846553555452774 | 1 | TRUE | FALSE | 1 | Hahn_only | 0.51 | 0.163 | TRUE | FALSE |
| RP9 | 0.223760073 | 0.002785672 | 0.05881531580509 | 0.844829899350447 | 1 | TRUE | FALSE | 1 | Hahn_only | 0.017 | 0.8592 | TRUE | FALSE |
| BNIP1 | 0.197406888 | 0.0000654408 | 0.0914397466898381 | 0.848184573252668 | 1 | TRUE | FALSE | 1 | Hahn_only | -0.146 | 0.09047 | FALSE | FALSE |
| RBMS1P1 | -0.520287388 | 0.00000130019 | -0.314993900764985 | 0.848376684484321 | -1 | TRUE | FALSE | 1 | Hahn_only | | | | FALSE |
| MDC1 | -0.132463116 | 0.04504988 | -0.0579398823353103 | 0.803677205073996 | -1 | TRUE | FALSE | 1 | Hahn_only | -0.091 | 0.129 | TRUE | FALSE |
| TMEM123 | -0.306464144 | 0.00000217168 | -0.0449384713193231 | 0.848780314968551 | -1 | TRUE | FALSE | 1 | Hahn_only | 0.051 | 0.5538 | FALSE | FALSE |
| EZR | -0.654822139 | 1.35248E-25 | -0.0663431873520822 | 0.8487849347981 | -1 | TRUE | FALSE | 1 | Hahn_only | -0.264 | 0.01382 | TRUE | TRUE |
| RAB24 | 0.735415753 | 8.97393E-17 | 0.160458436410243 | 0.8487849347981 | 1 | TRUE | FALSE | 1 | Hahn_only | 0.095 | 0.7399 | TRUE | FALSE |
| TCN2 | -0.640572369 | 1.114E-12 | -0.094809172233379 | 0.8487849347981 | -1 | TRUE | FALSE | 1 | Hahn_only | -0.37 | 0.04679 | TRUE | TRUE |
| INTS6 | -0.27822205 | 0.00000000435988 | -0.0649945132229099 | 0.8487849347981 | -1 | TRUE | FALSE | 1 | Hahn_only | -0.315 | 0.0004757 | TRUE | TRUE |
| THOC5 | -0.578629868 | 9.85584E-32 | -0.0358266286687142 | 0.848817581314044 | -1 | TRUE | FALSE | 1 | Hahn_only | -0.049 | 0.5232 | TRUE | FALSE |
| ZNF626 | 0.462326813 | 0.0000000178237 | 0.0815360314344969 | 0.84882685925956 | 1 | TRUE | FALSE | 1 | Hahn_only | 0.162 | 0.003101 | TRUE | TRUE |
| EGR3 | -1.180851036 | 0.0000420032 | -0.390505720391941 | 0.8487849347981 | -1 | TRUE | FALSE | 1 | Hahn_only | | | | FALSE |
| SMC3 | -0.241029501 | 0.00000024382 | -0.0311709836549498 | 0.84882685925956 | -1 | TRUE | FALSE | 1 | Hahn_only | -0.02 | 0.7755 | TRUE | FALSE |
| PHLDB3 | 0.413313488 | 0.0000192916 | 0.0993868867893733 | 0.848817581314044 | 1 | TRUE | FALSE | 1 | Hahn_only | 0.321 | 0.0007276 | TRUE | TRUE |
| SIRT4 | 0.426397031 | 0.000000543386 | 0.104887549790789 | 0.848975892993786 | 1 | TRUE | FALSE | 1 | Hahn_only | 0.177 | 0.1663 | TRUE | FALSE |
| TMEM248 | -0.37720989 | 2.04517E-48 | -0.0356726295214337 | 0.849222159861408 | -1 | TRUE | FALSE | 1 | Hahn_only | -0.228 | 0.0002379 | TRUE | TRUE |
| OGFRL1 | -0.525731248 | 0.0000000494798 | -0.0612252842224888 | 0.849222159861408 | -1 | TRUE | FALSE | 1 | Hahn_only | -0.023 | 0.8656 | TRUE | FALSE |
| RFTN1 | -0.434843299 | 0.0000000864307 | -0.0542485766678671 | 0.849222159861408 | -1 | TRUE | FALSE | 1 | Hahn_only | -0.297 | 0.05268 | TRUE | FALSE |
| CYTH2 | 0.143810847 | 0.025414067 | 0.0609577729865121 | 0.823830634671421 | 1 | TRUE | FALSE | 1 | Hahn_only | 0.11 | 0.2102 | TRUE | FALSE |
| PCDHGA2 | -0.202700325 | 0.033858173 | -0.0800384822356076 | 0.815391797830684 | -1 | TRUE | FALSE | 1 | Hahn_only | | | | FALSE |
| CLDND1 | -0.194641635 | 0.000530587 | -0.0536841376818092 | 0.8487849347981 | -1 | TRUE | FALSE | 1 | Hahn_only | -0.277 | 0.004662 | TRUE | TRUE |
| SLC25A33 | -0.339520944 | 0.000797835 | -0.116083769803177 | 0.8487849347981 | -1 | TRUE | FALSE | 1 | Hahn_only | -0.313 | 0.01136 | TRUE | TRUE |
| MTHFR | -0.301767668 | 0.000068664 | -0.0450612930150552 | 0.849580958987406 | -1 | TRUE | FALSE | 1 | Hahn_only | -0.126 | 0.2273 | TRUE | FALSE |
| DHX9 | -0.262485453 | 1.48555E-10 | -0.0301670258594929 | 0.84966534029483 | -1 | TRUE | FALSE | 1 | Hahn_only | -0.173 | 0.00779 | TRUE | TRUE |
| AC004812.2 | 0.499436169 | 0.000131098 | 0.13935492365996 | 0.849580958987406 | 1 | TRUE | FALSE | 1 | Hahn_only | | | | FALSE |
| SEZ6L | 2.416670467 | 7.93695E-11 | 0.299958655290212 | 0.849758102047133 | 1 | TRUE | FALSE | 1 | Hahn_only | 1.11 | 0.001095 | TRUE | TRUE |
| MCUR1 | 0.139419517 | 0.001079941 | 0.0587480214922733 | 0.848817581314044 | 1 | TRUE | FALSE | 1 | Hahn_only | 0.251 | 0.004229 | TRUE | TRUE |
| USP11 | 0.353054722 | 0.000000024843 | 0.0492434659226244 | 0.850013959618209 | 1 | TRUE | FALSE | 1 | Hahn_only | -0.036 | 0.7408 | FALSE | FALSE |
| NDUFB1 | 0.192842759 | 0.003336096 | 0.0668000328962058 | 0.846736629245546 | 1 | TRUE | FALSE | 1 | Hahn_only | -0.259 | 0.08566 | FALSE | FALSE |

| gene | hahn_logFC | hahn_padj | meyer_logFC | meyer_FDR | direction | sig_hahn | sig_meyer | n_sig_bulk | sig_source | sc_logFC_pseudobulk | sc_adjP_pseudobulk | sc_same_direction | sc_sig_adjP_lt0.05 |
|---|---|---|---|---|---|---|---|---|---|---|---|---|---|
| RWDD4 | -0.179815871 | 0.000371318 | -0.0627997531424386 | 0.849758102047133 | -1 | TRUE | FALSE | 1 | Hahn_only | -0.042 | 0.6523 | TRUE | FALSE |
| LINC00674 | -0.440481813 | 0.00000000684698 | -0.0612839510416036 | 0.850131727988864 | -1 | TRUE | FALSE | 1 | Hahn_only | | | | FALSE |
| NECTIN1 | -1.257617944 | 1.16999E-27 | -0.0951083802874404 | 0.850186255851778 | -1 | TRUE | FALSE | 1 | Hahn_only | -0.591 | 0.002431 | TRUE | TRUE |
| SDCBP | -0.24841109 | 0.04520297 | -0.0908185209945303 | 0.805101953954515 | -1 | TRUE | FALSE | 1 | Hahn_only | -0.357 | 0.08683 | TRUE | FALSE |
| ERRFI1 | -1.268357708 | 1.66115E-36 | -0.152013419152553 | 0.850728783464867 | -1 | TRUE | FALSE | 1 | Hahn_only | -1.242 | 0.000000004598 | TRUE | TRUE |
| DHODH | 0.410401322 | 0.00000000204971 | 0.0738229821179796 | 0.850728783464867 | 1 | TRUE | FALSE | 1 | Hahn_only | 0.144 | 0.1639 | TRUE | FALSE |
| ABCB8 | 0.274830507 | 0.00000523689 | 0.062098886169084 | 0.850728783464867 | 1 | TRUE | FALSE | 1 | Hahn_only | 0.093 | 0.3034 | TRUE | FALSE |
| TUB | -0.270252181 | 0.009674727 | -0.0677720944412944 | 0.841181051130893 | -1 | TRUE | FALSE | 1 | Hahn_only | 0.012 | 0.9628 | FALSE | FALSE |
| KIF9-AS1 | 0.618028685 | 0.00000222637 | 0.1499319845425 | 0.850999245516012 | 1 | TRUE | FALSE | 1 | Hahn_only | 0.054 | 0.6 | TRUE | FALSE |
| PPP2R2D | -0.245039452 | 0.000000194882 | -0.032745760634125 | 0.851034451122247 | -1 | TRUE | FALSE | 1 | Hahn_only | -0.054 | 0.3598 | TRUE | FALSE |
| ABCB1 | -1.176953913 | 0.000000746018 | -0.133337720436532 | 0.851034451122247 | -1 | TRUE | FALSE | 1 | Hahn_only | -0.849 | 0.04081 | TRUE | TRUE |
| ZSCAN9 | 0.276309164 | 0.000000933645 | 0.0689025049687138 | 0.851034451122247 | 1 | TRUE | FALSE | 1 | Hahn_only | 0.278 | 0.0007657 | TRUE | TRUE |
| USF3 | -0.333637452 | 0.00000438858 | -0.0360179158660295 | 0.851034451122247 | -1 | TRUE | FALSE | 1 | Hahn_only | -0.025 | 0.6759 | TRUE | FALSE |
| CAMKK2 | 0.103058648 | 0.029158822 | 0.0589815971928506 | 0.82202268989744 | 1 | TRUE | FALSE | 1 | Hahn_only | 0.176 | 0.01446 | TRUE | TRUE |
| MTMR10 | -0.542797252 | 2.93742E-26 | -0.0418130389175468 | 0.851640161597607 | -1 | TRUE | FALSE | 1 | Hahn_only | -0.078 | 0.2921 | TRUE | FALSE |
| EBNA1BP2 | -0.338516931 | 9.31701E-10 | -0.0537701643634998 | 0.851750811103928 | -1 | TRUE | FALSE | 1 | Hahn_only | -0.879 | 0.01209 | TRUE | TRUE |
| SYF2 | 0.153658066 | 0.003085256 | 0.0337106053020919 | 0.8487849347981 | 1 | TRUE | FALSE | 1 | Hahn_only | -0.556 | 0.00008047 | FALSE | TRUE |
| PEX11A | -0.290784886 | 0.000825808 | -0.0778626285986181 | 0.851174151390365 | -1 | TRUE | FALSE | 1 | Hahn_only | -0.274 | 0.1415 | TRUE | FALSE |
| GIPC3 | 0.653369707 | 0.00000000115494 | 0.116994333372073 | 0.852307257732838 | 1 | TRUE | FALSE | 1 | Hahn_only | 0.8 | 0.01045 | TRUE | TRUE |
| FAM107A | -1.148790054 | 2.49887E-22 | -0.113356518175703 | 0.852354132015655 | -1 | TRUE | FALSE | 1 | Hahn_only | -0.073 | 0.8289 | TRUE | FALSE |
| LRRC8C | -0.35331887 | 0.0000190707 | -0.0553535216118864 | 0.852569957642372 | -1 | TRUE | FALSE | 1 | Hahn_only | 0.482 | 0.000374 | FALSE | TRUE |
| AC074117.1 | 0.382363408 | 0.000414066 | 0.123462806165277 | 0.852307257732838 | 1 | TRUE | FALSE | 1 | Hahn_only | -0.025 | 0.8235 | FALSE | FALSE |
| PDRG1 | 0.342499685 | 4.02516E-10 | 0.0709016747830812 | 0.852997977842261 | 1 | TRUE | FALSE | 1 | Hahn_only | 0.204 | 0.09265 | TRUE | FALSE |
| HLTF | 0.356838768 | 0.00000375737 | 0.0413075044300928 | 0.853203905491352 | 1 | TRUE | FALSE | 1 | Hahn_only | 0.736 | 0.00000001073 | TRUE | TRUE |
| MGST3 | 0.313720728 | 0.000000220069 | 0.0503872823826394 | 0.853221134384842 | 1 | TRUE | FALSE | 1 | Hahn_only | 0.129 | 0.3706 | TRUE | FALSE |
| VPS53 | -0.201673751 | 0.0000575858 | -0.0383960353526945 | 0.853203905491352 | -1 | TRUE | FALSE | 1 | Hahn_only | 0.029 | 0.5192 | FALSE | FALSE |
| SRPK3 | 0.42842267 | 0.000000289872 | 0.0510815458979282 | 0.853501742780776 | 1 | TRUE | FALSE | 1 | Hahn_only | 0 | 0.9997 | FALSE | FALSE |
| SAT1 | -0.804454529 | 1.69154E-12 | -0.103266715121712 | 0.853672502386097 | -1 | TRUE | FALSE | 1 | Hahn_only | -0.838 | 0.0001136 | TRUE | TRUE |
| TECRL | 0.171782393 | 0.032872911 | 0.0635560435358671 | 0.821595868385254 | 1 | TRUE | FALSE | 1 | Hahn_only | 0.262 | 0.2496 | TRUE | FALSE |
| PSMD10 | 0.149806987 | 0.000918941 | 0.0919534456240318 | 0.853827109531221 | 1 | TRUE | FALSE | 1 | Hahn_only | | | | FALSE |
| TRPM7 | -0.688815227 | 5.0714E-13 | -0.0536188051424034 | 0.85495022446277 | -1 | TRUE | FALSE | 1 | Hahn_only | -0.741 | 0.000004916 | TRUE | TRUE |
| CBLB | -0.218913904 | 0.027748805 | -0.0817349097452354 | 0.827926025981037 | -1 | TRUE | FALSE | 1 | Hahn_only | -0.875 | 0.0000005749 | TRUE | TRUE |
| TCF20 | -0.367686388 | 1.96274E-11 | -0.0403615143706022 | 0.855816994900967 | -1 | TRUE | FALSE | 1 | Hahn_only | 0.12 | 0.04447 | FALSE | TRUE |
| GLYR1 | -0.296103409 | 6.41933E-13 | -0.0318613556855456 | 0.85581711007269 | -1 | TRUE | FALSE | 1 | Hahn_only | -0.395 | 0.00000003637 | TRUE | TRUE |
| CBY1 | 0.255391518 | 0.000000151298 | 0.0507646312259703 | 0.855816994900967 | 1 | TRUE | FALSE | 1 | Hahn_only | -0.07 | 0.4563 | FALSE | FALSE |
| CHCHD4 | -0.291065886 | 0.0000147674 | -0.0725805089386944 | 0.85581711007269 | -1 | TRUE | FALSE | 1 | Hahn_only | -0.198 | 0.3085 | TRUE | FALSE |
| CDK5RAP3 | 0.70551339 | 0.0000977518 | 0.100859130718263 | 0.855816994900967 | 1 | TRUE | FALSE | 1 | Hahn_only | 0.033 | 0.7186 | TRUE | FALSE |
| FBXL19-AS1 | -0.819738415 | 2.38907E-12 | -0.156801469862993 | 0.856043332569509 | -1 | TRUE | FALSE | 1 | Hahn_only | -0.233 | 0.2091 | TRUE | FALSE |
| ZNF442 | 0.41327805 | 0.00000722449 | 0.120279654285788 | 0.856082684620902 | 1 | TRUE | FALSE | 1 | Hahn_only | 0.379 | 0.001835 | TRUE | TRUE |
| C3orf14 | 0.448508115 | 0.000324138 | 0.235275776847979 | 0.856082684620902 | 1 | TRUE | FALSE | 1 | Hahn_only | 0.405 | 0.06626 | TRUE | FALSE |
| ORC3 | 0.128662545 | 0.004405334 | 0.0450658058525786 | 0.852307257732838 | 1 | TRUE | FALSE | 1 | Hahn_only | 0.231 | 0.001144 | TRUE | TRUE |
| ECI2 | 0.217361393 | 0.00000377534 | 0.0479813330456607 | 0.856905274962198 | 1 | TRUE | FALSE | 1 | Hahn_only | -0.138 | 0.3259 | FALSE | FALSE |
| AL135925.1 | 0.243158163 | 0.015899445 | 0.130320375296736 | 0.841181051130893 | 1 | TRUE | FALSE | 1 | Hahn_only | -0.112 | 0.5776 | FALSE | FALSE |
| ABCA1 | -0.712306208 | 0.000000633387 | -0.104012053821453 | 0.857281849841789 | -1 | TRUE | FALSE | 1 | Hahn_only | -0.591 | 0.0006697 | TRUE | TRUE |
| TUBG1 | -0.389042672 | 0.00000934979 | -0.0889122612710291 | 0.857341111052528 | -1 | TRUE | FALSE | 1 | Hahn_only | -0.62 | 0.01186 | TRUE | TRUE |
| TP53INP1 | 0.384415961 | 0.0000357577 | 0.0546143966793918 | 0.857399840047152 | 1 | TRUE | FALSE | 1 | Hahn_only | 0.371 | 0.00385 | TRUE | TRUE |
| IFIT3 | 1.136234357 | 1.39216E-14 | 0.123470678239748 | 0.857481494085622 | 1 | TRUE | FALSE | 1 | Hahn_only | 0.316 | 0.1576 | TRUE | FALSE |
| TOX4 | -0.170454626 | 0.0000000522464 | -0.0342431478457389 | 0.857506000967123 | -1 | TRUE | FALSE | 1 | Hahn_only | -0.116 | 0.04119 | TRUE | TRUE |
| ARHGDIA | -0.468587245 | 5.43204E-13 | -0.0438359643777992 | 0.857551499956966 | -1 | TRUE | FALSE | 1 | Hahn_only | -0.913 | 0.02546 | TRUE | TRUE |
| AP001160.3 | 0.394724765 | 0.000241793 | 0.117866282990692 | 0.857341111052528 | 1 | TRUE | FALSE | 1 | Hahn_only | | | | FALSE |
| HADHB | -0.384483633 | 0.000110496 | -0.0808324722327826 | 0.857481494085622 | -1 | TRUE | FALSE | 1 | Hahn_only | -0.732 | 0.001345 | TRUE | TRUE |
| CCDC68 | -0.598464013 | 0.00000000554711 | -0.0959130671657939 | 0.857696396678569 | -1 | TRUE | FALSE | 1 | Hahn_only | -0.109 | 0.6598 | TRUE | FALSE |
| PYROXD2 | 1.073518086 | 1.54322E-21 | 0.0858776338361781 | 0.857713135471219 | 1 | TRUE | FALSE | 1 | Hahn_only | 0.609 | 0.0000007292 | TRUE | TRUE |
| MIER3 | -0.154454151 | 0.007594508 | -0.0507180766239322 | 0.850186255851778 | -1 | TRUE | FALSE | 1 | Hahn_only | -0.05 | 0.5632 | TRUE | FALSE |
| ACVR2A | 0.190346227 | 0.000876674 | 0.0693774978717446 | 0.857399840047152 | 1 | TRUE | FALSE | 1 | Hahn_only | 0.162 | 0.01985 | TRUE | TRUE |
| RAB8A | -0.21423725 | 0.000991991 | -0.0438429458349352 | 0.857341111052528 | -1 | TRUE | FALSE | 1 | Hahn_only | 0.07 | 0.4443 | FALSE | FALSE |

| gene | hahn_logFC | hahn_padj | meyer_logFC | meyer_FDR | direction | sig_hahn | sig_meyer | n_sig_bulk | sig_source | sc_logFC_pseudobulk | sc_adjP_pseudobulk | sc_same_direction | sc_sig_adjP_lt0.05 |
|---|---|---|---|---|---|---|---|---|---|---|---|---|---|
| TIMM50 | -0.135871518 | 0.001517905 | -0.0458160923182705 | 0.857399840047152 | -1 | TRUE | FALSE | 1 | Hahn_only | 0.037 | 0.7281 | FALSE | FALSE |
| SGPP1 | -0.270136152 | 0.00000129097 | -0.0780752262041097 | 0.859067592943302 | -1 | TRUE | FALSE | 1 | Hahn_only | -0.15 | 0.0184 | TRUE | TRUE |
| HMGN3-AS1 | -0.197250503 | 0.020513203 | -0.114755533953728 | 0.838741531656121 | -1 | TRUE | FALSE | 1 | Hahn_only | -0.144 | 0.4486 | TRUE | FALSE |
| ERO1B | -0.410476176 | 0.000000824404 | -0.0644684422648083 | 0.859275768455028 | -1 | TRUE | FALSE | 1 | Hahn_only | -0.101 | 0.2657 | TRUE | FALSE |
| GPRASP2 | 0.541949957 | 1.75419E-28 | 0.0657821907563069 | 0.859296145461868 | 1 | TRUE | FALSE | 1 | Hahn_only | | | | FALSE |
| WWP1 | -0.645086121 | 3.90886E-34 | -0.0397209364159688 | 0.859296145461868 | -1 | TRUE | FALSE | 1 | Hahn_only | -0.135 | 0.0328 | TRUE | TRUE |
| ALG8 | -0.232962886 | 0.0000391132 | -0.0692731158816662 | 0.859296145461868 | -1 | TRUE | FALSE | 1 | Hahn_only | -0.069 | 0.2742 | TRUE | FALSE |
| ZKSCAN3 | 0.203776132 | 0.008659521 | 0.0808541002837289 | 0.850728783464867 | 1 | TRUE | FALSE | 1 | Hahn_only | 0.434 | 0.00003933 | TRUE | TRUE |
| FOLR2 | -0.688903395 | 0.001021672 | -0.146225401711302 | 0.858563225298006 | -1 | TRUE | FALSE | 1 | Hahn_only | -0.287 | 0.4084 | TRUE | FALSE |
| MCPH1 | -0.299480116 | 7.57585E-11 | -0.04640765719157 | 0.8596237224051 | -1 | TRUE | FALSE | 1 | Hahn_only | -0.002 | 0.9706 | TRUE | FALSE |
| YES1 | -0.427370962 | 5.48675E-10 | -0.0507085172312874 | 0.859807879095296 | -1 | TRUE | FALSE | 1 | Hahn_only | 0.062 | 0.4265 | FALSE | FALSE |
| RTN4IP1 | 0.299193172 | 0.0000535065 | 0.0696841851976528 | 0.859807879095296 | 1 | TRUE | FALSE | 1 | Hahn_only | 0.369 | 0.0002651 | TRUE | TRUE |
| ADA2 | 0.527536085 | 0.007475217 | 0.163181594825393 | 0.852748235914897 | 1 | TRUE | FALSE | 1 | Hahn_only | 0.581 | 0.00001322 | TRUE | TRUE |
| WDHD1 | 0.230633375 | 0.011674406 | 0.0944825883221467 | 0.848817581314044 | 1 | TRUE | FALSE | 1 | Hahn_only | 0.249 | 0.01382 | TRUE | TRUE |
| SENP1 | -0.298908608 | 0.00000000280282 | -0.0663056635743003 | 0.86060074032937 | -1 | TRUE | FALSE | 1 | Hahn_only | -0.041 | 0.4575 | TRUE | FALSE |
| NRAV | -0.269705288 | 0.004693923 | -0.100453253189809 | 0.85598458024249 | -1 | TRUE | FALSE | 1 | Hahn_only | 0.238 | 0.0539 | FALSE | FALSE |
| VEZF1 | -0.344512827 | 5.87224E-11 | -0.0409766554333573 | 0.86081493935394 | -1 | TRUE | FALSE | 1 | Hahn_only | -0.014 | 0.8975 | TRUE | FALSE |
| NSMCE2 | -0.286355594 | 0.0000000862275 | -0.0508022742710968 | 0.86081493935394 | -1 | TRUE | FALSE | 1 | Hahn_only | -0.096 | 0.01496 | TRUE | TRUE |
| C1orf54 | 0.555765238 | 0.000000555282 | 0.104561934856038 | 0.86081493935394 | 1 | TRUE | FALSE | 1 | Hahn_only | 0.533 | 0.00008886 | TRUE | TRUE |
| ZNF205 | 0.153461428 | 0.012871737 | 0.08770095799959 | 0.848184573252668 | 1 | TRUE | FALSE | 1 | Hahn_only | 0.175 | 0.07382 | TRUE | FALSE |
| TBCC | 0.121486516 | 0.017593517 | 0.0731455574424948 | 0.843556791236362 | 1 | TRUE | FALSE | 1 | Hahn_only | | | | FALSE |
| SLC25A24 | -0.291204454 | 0.0000886839 | -0.0460366734761593 | 0.8614410962713 | -1 | TRUE | FALSE | 1 | Hahn_only | -0.04 | 0.5987 | TRUE | FALSE |
| GJA4 | -0.919608603 | 1.22576E-22 | -0.0770836403006806 | 0.861694919265427 | -1 | TRUE | FALSE | 1 | Hahn_only | -0.65 | 0.004362 | TRUE | TRUE |
| FMO5 | -3.153287825 | 2.42231E-32 | -0.153023827377335 | 0.86198469543137 | -1 | TRUE | FALSE | 1 | Hahn_only | -0.029 | 0.7983 | TRUE | FALSE |
| TIMP4 | -2.202985676 | 1.90579E-42 | -0.145733971087111 | 0.86198469543137 | -1 | TRUE | FALSE | 1 | Hahn_only | -2.325 | 0.000000665 | TRUE | TRUE |
| KCNAB2 | -0.939446334 | 0.0000000064195 | -0.148567428800887 | 0.86198469543137 | -1 | TRUE | FALSE | 1 | Hahn_only | -0.428 | 0.0003132 | TRUE | TRUE |
| RAPH1 | -0.750809479 | 7.49729E-22 | -0.0556919407644304 | 0.862109799896442 | -1 | TRUE | FALSE | 1 | Hahn_only | -0.133 | 0.03951 | TRUE | TRUE |
| HNRNPUL1 | -0.260666963 | 2.8358E-10 | -0.0286695667369818 | 0.862116648925573 | -1 | TRUE | FALSE | 1 | Hahn_only | -0.134 | 0.01258 | TRUE | TRUE |
| FOXK1 | -0.237586942 | 0.01208429 | -0.0470941232217752 | 0.850131727988864 | -1 | TRUE | FALSE | 1 | Hahn_only | -0.19 | 0.01575 | TRUE | TRUE |
| SLC2A9 | -0.566648023 | 0.000000458668 | -0.110935333280584 | 0.862532092091162 | -1 | TRUE | FALSE | 1 | Hahn_only | -0.55 | 0.0004084 | TRUE | TRUE |
| SETMAR | 0.354313998 | 0.00000000325816 | 0.0639821305120657 | 0.863024968072565 | 1 | TRUE | FALSE | 1 | Hahn_only | 0.042 | 0.659 | TRUE | FALSE |
| AK3 | -0.252545934 | 0.002251795 | -0.0387539557810967 | 0.860779039365067 | -1 | TRUE | FALSE | 1 | Hahn_only | 0.021 | 0.8612 | FALSE | FALSE |
| GOT1 | -0.248163402 | 0.000115719 | -0.0492457023560624 | 0.863018285138944 | -1 | TRUE | FALSE | 1 | Hahn_only | -0.51 | 0.007516 | TRUE | TRUE |
| NRDC | -0.424135558 | 1.26318E-27 | -0.0279174191416871 | 0.863290966877298 | -1 | TRUE | FALSE | 1 | Hahn_only | -0.157 | 0.0005728 | TRUE | TRUE |
| DDX39A | -0.545835008 | 8.27214E-14 | -0.066845703727274 | 0.86331124242228 | -1 | TRUE | FALSE | 1 | Hahn_only | -0.354 | 0.0006114 | TRUE | TRUE |
| PLA2G2A | -5.012661531 | 4.28624E-42 | -0.50928585935963 | 0.863575702701999 | -1 | TRUE | FALSE | 1 | Hahn_only | -3.429 | 0.0000002377 | TRUE | TRUE |
| TBC1D20 | -0.161545243 | 0.000000144097 | -0.0393611761863357 | 0.863575702701999 | -1 | TRUE | FALSE | 1 | Hahn_only | -0.093 | 0.1601 | TRUE | FALSE |
| FAM86C1 | 0.346812699 | 0.002805017 | 0.143214639170379 | 0.86081493935394 | 1 | TRUE | FALSE | 1 | Hahn_only | -0.008 | 0.9727 | FALSE | FALSE |
| MT1L | 0.2410049 | 0.042402427 | 0.16599624330903 | 0.821308868527984 | 1 | TRUE | FALSE | 1 | Hahn_only | | | | FALSE |
| WLS | 0.18493982 | 0.000919498 | 0.0453464265535879 | 0.863290966877298 | 1 | TRUE | FALSE | 1 | Hahn_only | 0.254 | 0.004488 | TRUE | TRUE |
| SKIDA1 | 0.2676779 | 0.013356789 | 0.143674938137872 | 0.851034451122247 | 1 | TRUE | FALSE | 1 | Hahn_only | 0.423 | 0.05301 | TRUE | FALSE |
| DENND6B | 1.043089535 | 2.19563E-19 | 0.169189873185331 | 0.864476137725004 | 1 | TRUE | FALSE | 1 | Hahn_only | 0.963 | 0.0000001171 | TRUE | TRUE |
| TARS2 | 0.382710311 | 4.93016E-14 | 0.043411817742693 | 0.864476137725004 | 1 | TRUE | FALSE | 1 | Hahn_only | 0.222 | 0.004173 | TRUE | TRUE |
| PPARG | -0.643094575 | 2.34461E-12 | -0.0798308918849169 | 0.864476137725004 | -1 | TRUE | FALSE | 1 | Hahn_only | -0.481 | 0.00491 | TRUE | TRUE |
| C8orf88 | -0.95709185 | 6.1501E-28 | -0.0682866367247391 | 0.864533171781469 | -1 | TRUE | FALSE | 1 | Hahn_only | -0.474 | 0.002921 | TRUE | TRUE |
| GTF2H3 | 0.262682916 | 0.00000419372 | 0.0755710256576797 | 0.864533171781469 | 1 | TRUE | FALSE | 1 | Hahn_only | 0.125 | 0.09821 | TRUE | FALSE |
| ATP8B2 | -0.153176645 | 0.015174416 | -0.0680150260520719 | 0.84938083726356 | -1 | TRUE | FALSE | 1 | Hahn_only | -0.047 | 0.589 | TRUE | FALSE |
| SNAI3 | -0.965016786 | 0.000149128 | -0.315591958540129 | 0.864476137725004 | -1 | TRUE | FALSE | 1 | Hahn_only | 0.388 | 0.02931 | FALSE | TRUE |
| FAM86DP | 0.573223221 | 0.000381151 | 0.104485320454274 | 0.864533171781469 | 1 | TRUE | FALSE | 1 | Hahn_only | | | | FALSE |
| ODF2L | 0.22623994 | 0.009625628 | 0.0399895283560579 | 0.855816994900967 | 1 | TRUE | FALSE | 1 | Hahn_only | 0.299 | 0.0117 | TRUE | TRUE |
| TSEN15 | 0.153766243 | 0.00029456 | 0.0568916060394543 | 0.865159714286375 | 1 | TRUE | FALSE | 1 | Hahn_only | 0.001 | 0.9923 | TRUE | FALSE |
| HYKK | 0.247367951 | 0.00104562 | 0.0874721047087862 | 0.864476137725004 | 1 | TRUE | FALSE | 1 | Hahn_only | 0.508 | 0.0001318 | TRUE | TRUE |
| C2orf76 | 0.24125377 | 0.000427377 | 0.177546880683062 | 0.865112173698839 | 1 | TRUE | FALSE | 1 | Hahn_only | 0.19 | 0.01466 | TRUE | TRUE |
| HNRNPLL | -0.131841037 | 0.006376381 | -0.0473228868719722 | 0.859296145461868 | -1 | TRUE | FALSE | 1 | Hahn_only | -0.172 | 0.005406 | TRUE | TRUE |
| ZDHHC6 | -0.108774059 | 0.023673296 | -0.0504307161919116 | 0.842443176500771 | -1 | TRUE | FALSE | 1 | Hahn_only | -0.043 | 0.5267 | TRUE | FALSE |
| PDPK1 | -0.301599515 | 1.72315E-10 | -0.0294901851138612 | 0.866543580573927 | -1 | TRUE | FALSE | 1 | Hahn_only | -0.089 | 0.0627 | TRUE | FALSE |

| gene | hahn_logFC | hahn_padj | meyer_logFC | meyer_FDR | direction | sig_hahn | sig_meyer | n_sig_bulk | sig_source | sc_logFC_pseudobulk | sc_adjP_pseudobulk | sc_same_direction | sc_sig_adjP_lt0.05 |
|---|---|---|---|---|---|---|---|---|---|---|---|---|---|
| STXBP4 | -0.398477782 | 2.77846E-11 | -0.0649981457661518 | 0.866608899332697 | -1 | TRUE | FALSE | 1 | Hahn_only | -0.071 | 0.3232 | TRUE | FALSE |
| KMT2C | -0.433543283 | 0.00000000482863 | -0.0235757555126529 | 0.866608899332697 | -1 | TRUE | FALSE | 1 | Hahn_only | -0.131 | 0.0009251 | TRUE | TRUE |
| PRDX6 | -0.634042124 | 1.90177E-22 | -0.0428726426423229 | 0.866658430983277 | -1 | TRUE | FALSE | 1 | Hahn_only | -1.816 | 0.00000001895 | TRUE | TRUE |
| GSK3A | -0.23787164 | 0.000000385814 | -0.0607572008818159 | 0.866658430983277 | -1 | TRUE | FALSE | 1 | Hahn_only | -0.23 | 0.001048 | TRUE | TRUE |
| NCK1 | -0.180922265 | 0.000101549 | -0.0573643637950565 | 0.866608899332697 | -1 | TRUE | FALSE | 1 | Hahn_only | -0.048 | 0.5095 | TRUE | FALSE |
| HCN2 | -0.84108509 | 0.003922549 | -0.163386826442854 | 0.863018285138944 | -1 | TRUE | FALSE | 1 | Hahn_only | -0.321 | 0.22 | TRUE | FALSE |
| AL132656.1 | -0.526136762 | 0.000267342 | -0.102153844540388 | 0.866726424385841 | -1 | TRUE | FALSE | 1 | Hahn_only | | | | FALSE |
| AC008969.1 | 0.524006514 | 0.000264658 | 0.0498862135442118 | 0.866768206892402 | 1 | TRUE | FALSE | 1 | Hahn_only | 0.141 | 0.07765 | TRUE | FALSE |
| MAPKAPK5 | -0.10309306 | 0.000473837 | -0.0351214779105935 | 0.866658430983277 | -1 | TRUE | FALSE | 1 | Hahn_only | -0.079 | 0.2206 | TRUE | FALSE |
| ERICH1 | -0.187752694 | 0.000546014 | -0.0549833745370756 | 0.866608899332697 | -1 | TRUE | FALSE | 1 | Hahn_only | -0.21 | 0.005647 | TRUE | TRUE |
| SMIM29 | 0.254624742 | 0.000901349 | 0.0911327761250603 | 0.866608899332697 | 1 | TRUE | FALSE | 1 | Hahn_only | -0.375 | 0.2791 | FALSE | FALSE |
| C11orf21 | 0.525261386 | 0.0000916344 | 0.102633618932473 | 0.868212308404446 | 1 | TRUE | FALSE | 1 | Hahn_only | 0.849 | 0.00464 | TRUE | TRUE |
| AL355987.4 | 0.498287599 | 0.011053061 | 0.151143650701182 | 0.857341111052528 | 1 | TRUE | FALSE | 1 | Hahn_only | | | | FALSE |
| SNX14 | -0.123540618 | 0.004886317 | -0.0412321381073245 | 0.863575702701999 | -1 | TRUE | FALSE | 1 | Hahn_only | 0.073 | 0.08307 | FALSE | FALSE |
| MEIS3P1 | -0.44890596 | 0.00000137143 | -0.0911445818039668 | 0.868546833230825 | -1 | TRUE | FALSE | 1 | Hahn_only | | | | FALSE |
| JPH1 | -0.389242577 | 0.0000531413 | -0.0549097520025534 | 0.868546833230825 | -1 | TRUE | FALSE | 1 | Hahn_only | -0.382 | 0.1032 | TRUE | FALSE |
| LIFR-AS1 | 0.276585654 | 0.004496102 | 0.0962398273617451 | 0.864533171781469 | 1 | TRUE | FALSE | 1 | Hahn_only | 0.262 | 0.1813 | TRUE | FALSE |
| ART4 | -0.880073041 | 0.00000000488964 | -0.114779193681492 | 0.86909432871095 | -1 | TRUE | FALSE | 1 | Hahn_only | 0.001 | 0.9954 | FALSE | FALSE |
| EMB | -0.702549833 | 0.000602081 | -0.13635676073005 | 0.868546833230825 | -1 | TRUE | FALSE | 1 | Hahn_only | 0.047 | 0.8671 | FALSE | FALSE |
| HINT1 | -0.153604014 | 0.01168629 | -0.0407901427089182 | 0.857696396678569 | -1 | TRUE | FALSE | 1 | Hahn_only | -1.136 | 0.0008101 | TRUE | TRUE |
| ORMDL2 | -0.457920101 | 0.00000000889168 | -0.115080840881772 | 0.869406309606741 | -1 | TRUE | FALSE | 1 | Hahn_only | -0.24 | 0.07542 | TRUE | FALSE |
| PCDH1 | -0.921863771 | 3.23087E-26 | -0.0651942125530612 | 0.869423045985669 | -1 | TRUE | FALSE | 1 | Hahn_only | -0.278 | 0.1236 | TRUE | FALSE |
| CAP1 | -0.482441106 | 2.53868E-12 | -0.0536892622454679 | 0.869813713938609 | -1 | TRUE | FALSE | 1 | Hahn_only | -0.312 | 0.002933 | TRUE | TRUE |
| ZNF835 | 0.577333128 | 0.000000231834 | 0.0984636572622818 | 0.869813713938609 | 1 | TRUE | FALSE | 1 | Hahn_only | 0.365 | 0.05051 | TRUE | FALSE |
| SAMD8 | -0.413504087 | 0.000000509788 | -0.040970715989552 | 0.869813713938609 | -1 | TRUE | FALSE | 1 | Hahn_only | -0.189 | 0.009767 | TRUE | TRUE |
| POMC | 0.585235811 | 0.021200582 | 0.306836203733343 | 0.848817581314044 | 1 | TRUE | FALSE | 1 | Hahn_only | | | | FALSE |
| EIF4HP1 | -0.244633946 | 0.000232559 | -0.167411750968448 | 0.869813713938609 | -1 | TRUE | FALSE | 1 | Hahn_only | | | | FALSE |
| OLFM1 | -1.170313614 | 5.06025E-27 | -0.0955766582353328 | 0.870358220938807 | -1 | TRUE | FALSE | 1 | Hahn_only | -0.162 | 0.5852 | TRUE | FALSE |
| EML2 | 0.424950683 | 8.23303E-12 | 0.0622028215961897 | 0.870358220938807 | 1 | TRUE | FALSE | 1 | Hahn_only | 0.154 | 0.02584 | TRUE | TRUE |
| HSD17B8 | 0.721142336 | 1.61418E-20 | 0.100137854096921 | 0.870393404931868 | 1 | TRUE | FALSE | 1 | Hahn_only | | | | FALSE |
| IL1R1 | -1.407281256 | 2.84112E-30 | -0.0983160791390724 | 0.870393404931868 | -1 | TRUE | FALSE | 1 | Hahn_only | -0.299 | 0.2309 | TRUE | FALSE |
| MAGED2 | 0.388690148 | 2.54021E-11 | 0.0542513840646648 | 0.870393404931868 | 1 | TRUE | FALSE | 1 | Hahn_only | 1.022 | 0.0004017 | TRUE | TRUE |
| CAMK2A | 0.465352542 | 7.76688E-11 | 0.0574934182724901 | 0.870393404931868 | 1 | TRUE | FALSE | 1 | Hahn_only | 0.507 | 0.01723 | TRUE | TRUE |
| PSTK | 0.483857986 | 0.00000000123168 | 0.122121678181671 | 0.870393404931868 | 1 | TRUE | FALSE | 1 | Hahn_only | 0.259 | 0.0002835 | TRUE | TRUE |
| IMP4 | -0.111406015 | 0.04910487 | -0.0580581120622666 | 0.822015296843694 | -1 | TRUE | FALSE | 1 | Hahn_only | -0.799 | 0.0003367 | TRUE | TRUE |
| GVINP1 | 1.025922793 | 3.87054E-11 | 0.0687039829301507 | 0.871273928677406 | 1 | TRUE | FALSE | 1 | Hahn_only | | | | FALSE |
| NAA10 | 0.192949157 | 0.047261767 | 0.100517522247419 | 0.824091946416892 | 1 | TRUE | FALSE | 1 | Hahn_only | | | | FALSE |
| MTFR1 | -0.879033255 | 5.35998E-34 | -0.0667824721729262 | 0.871466490161181 | -1 | TRUE | FALSE | 1 | Hahn_only | -0.863 | 0.000000009016 | TRUE | TRUE |
| ATOH8 | -0.83335685 | 2.31789E-17 | -0.0802936615534349 | 0.87151376173526 | -1 | TRUE | FALSE | 1 | Hahn_only | -0.572 | 0.0003201 | TRUE | TRUE |
| FZD2 | 0.679665638 | 0.00000172909 | 0.185113598974534 | 0.87151376173526 | 1 | TRUE | FALSE | 1 | Hahn_only | | | | FALSE |
| FBXO42 | -0.273410023 | 0.00000639934 | -0.0430103874155864 | 0.87151376173526 | -1 | TRUE | FALSE | 1 | Hahn_only | -0.31 | 0.00003135 | TRUE | TRUE |
| EXOSC6 | -0.429517712 | 0.0000130088 | -0.0885372836089296 | 0.87151376173526 | -1 | TRUE | FALSE | 1 | Hahn_only | -0.071 | 0.7737 | TRUE | FALSE |
| NCK2 | -0.198529688 | 0.0000694889 | -0.0392660229773876 | 0.87151376173526 | -1 | TRUE | FALSE | 1 | Hahn_only | 0.18 | 0.04098 | FALSE | TRUE |
| JUNB | -1.40706177 | 3.58294E-11 | -0.259632791889779 | 0.871801078242618 | -1 | TRUE | FALSE | 1 | Hahn_only | -1.924 | 0.001337 | TRUE | TRUE |
| PHF20 | -0.239785487 | 0.00000019392 | -0.0317826963303752 | 0.871985875758657 | -1 | TRUE | FALSE | 1 | Hahn_only | -0.351 | 0.0000001174 | TRUE | TRUE |
| RNF138 | -0.228398116 | 0.001730466 | -0.0882692763595407 | 0.870393404931868 | -1 | TRUE | FALSE | 1 | Hahn_only | -0.164 | 0.003313 | TRUE | TRUE |
| ZPR1 | -0.476518239 | 1.27475E-13 | -0.0615857500379461 | 0.872185459979378 | -1 | TRUE | FALSE | 1 | Hahn_only | -0.431 | 0.01775 | TRUE | TRUE |
| FAM20C | -0.398739771 | 0.00000000298834 | -0.0575562304905651 | 0.872185459979378 | -1 | TRUE | FALSE | 1 | Hahn_only | -0.498 | 0.0001032 | TRUE | TRUE |
| ARHGAP4 | -0.300145756 | 0.014593732 | -0.0926379015099467 | 0.857667762636432 | -1 | TRUE | FALSE | 1 | Hahn_only | -0.208 | 0.1797 | TRUE | FALSE |
| CNNM4 | 0.222272882 | 0.00426716 | 0.0612136492922522 | 0.868045864949695 | 1 | TRUE | FALSE | 1 | Hahn_only | 0.2 | 0.02379 | TRUE | TRUE |
| MS4A6A | -1.18867591 | 0.0000000349706 | -0.117761337716629 | 0.872450770734653 | -1 | TRUE | FALSE | 1 | Hahn_only | -0.669 | 0.008346 | TRUE | TRUE |
| ADGRD1 | -0.437673822 | 0.001041158 | -0.0909374000607408 | 0.87151376173526 | -1 | TRUE | FALSE | 1 | Hahn_only | -0.928 | 0.0000001797 | TRUE | TRUE |
| SEC23B | -0.248104795 | 0.000400564 | -0.0667820492036033 | 0.872185459979378 | -1 | TRUE | FALSE | 1 | Hahn_only | 0.011 | 0.9059 | FALSE | FALSE |
| MEGF9 | -0.327650545 | 0.02314666 | -0.089116682101985 | 0.849580958987406 | -1 | TRUE | FALSE | 1 | Hahn_only | -0.059 | 0.704 | TRUE | FALSE |
| ITM2C | 0.210231147 | 0.0451701 | 0.0954971279300576 | 0.827926025981037 | 1 | TRUE | FALSE | 1 | Hahn_only | 0.435 | 0.1572 | TRUE | FALSE |
| PI4KB | -0.153365074 | 0.0000506096 | -0.028047907051762 | 0.873171694687588 | -1 | TRUE | FALSE | 1 | Hahn_only | 0.049 | 0.4477 | FALSE | FALSE |

| gene | hahn_logFC | hahn_padj | meyer_logFC | meyer_FDR | direction | sig_hahn | sig_meyer | n_sig_bulk | sig_source | sc_logFC_pseudobulk | sc_adjP_pseudobulk | sc_same_direction | sc_sig_adjP_lt0.05 |
|---|---|---|---|---|---|---|---|---|---|---|---|---|---|
| ARRB2 | -0.45119653 | 0.004094693 | -0.0968141862261502 | 0.869423045985669 | -1 | TRUE | FALSE | 1 | Hahn_only | -0.571 | 0.00916 | TRUE | TRUE |
| SDC3 | 0.206777726 | 0.002045526 | 0.0543949734427569 | 0.87151376173526 | 1 | TRUE | FALSE | 1 | Hahn_only | 0.077 | 0.7032 | TRUE | FALSE |
| MCF2L | -0.34865214 | 0.003403479 | -0.0768972349739847 | 0.870393404931868 | -1 | TRUE | FALSE | 1 | Hahn_only | -0.241 | 0.3121 | TRUE | FALSE |
| NDUFAF2 | -0.222751915 | 0.000123344 | -0.0546075145499496 | 0.873741402857406 | -1 | TRUE | FALSE | 1 | Hahn_only | -0.268 | 0.0001382 | TRUE | TRUE |
| CAT | -0.230703742 | 0.007031502 | -0.0566205232010639 | 0.866907953678384 | -1 | TRUE | FALSE | 1 | Hahn_only | -0.179 | 0.3201 | TRUE | FALSE |
| WRAP73 | 0.144869639 | 0.010230441 | 0.0806387060957075 | 0.863887958337541 | 1 | TRUE | FALSE | 1 | Hahn_only | -0.281 | 0.01102 | FALSE | TRUE |
| HTRA1 | 0.704663171 | 4.33157E-19 | 0.0604052023382085 | 0.874741394763633 | 1 | TRUE | FALSE | 1 | Hahn_only | 1.1 | 0.0000009736 | TRUE | TRUE |
| POC1B | -0.252503071 | 0.000000754237 | -0.0664309490190529 | 0.874741394763633 | -1 | TRUE | FALSE | 1 | Hahn_only | -0.277 | 0.001815 | TRUE | TRUE |
| TRNAU1AP | 0.160053409 | 0.008239017 | 0.0595406695241942 | 0.866608899332697 | 1 | TRUE | FALSE | 1 | Hahn_only | -0.107 | 0.03372 | FALSE | TRUE |
| AC022364.1 | 0.4317156 | 0.00000106803 | 0.106141583228391 | 0.874902024580667 | 1 | TRUE | FALSE | 1 | Hahn_only | 0.143 | 0.5263 | TRUE | FALSE |
| MYOM2 | 0.250411219 | 0.003396333 | 0.0703733283820575 | 0.87151376173526 | 1 | TRUE | FALSE | 1 | Hahn_only | 0.039 | 0.8908 | TRUE | FALSE |
| GTF2F2 | 0.36822944 | 8.54175E-13 | 0.0367919670606293 | 0.87497551518488 | 1 | TRUE | FALSE | 1 | Hahn_only | 0.111 | 0.03977 | TRUE | TRUE |
| MAP3K4 | -0.23032467 | 0.000304111 | -0.0314323948691906 | 0.87497551518488 | -1 | TRUE | FALSE | 1 | Hahn_only | 0.033 | 0.5499 | FALSE | FALSE |
| KCTD3 | -0.347480372 | 9.53273E-13 | -0.0357339379519481 | 0.875368180742976 | -1 | TRUE | FALSE | 1 | Hahn_only | -0.136 | 0.0606 | TRUE | FALSE |
| PRICKLE3 | -0.372668218 | 0.00000000469657 | -0.0796751714436131 | 0.875368180742976 | -1 | TRUE | FALSE | 1 | Hahn_only | -0.373 | 0.0002741 | TRUE | TRUE |
| LAMB1 | -0.464967543 | 0.00000354448 | -0.0563844433390353 | 0.875368180742976 | -1 | TRUE | FALSE | 1 | Hahn_only | -0.323 | 0.0323 | TRUE | TRUE |
| RAB11A | -0.168287335 | 0.000356876 | -0.0347669039698298 | 0.87502597410669 | -1 | TRUE | FALSE | 1 | Hahn_only | -0.162 | 0.008149 | TRUE | TRUE |
| CREB3 | -0.252272356 | 0.00000249366 | -0.0677097627298032 | 0.87540171142461 | -1 | TRUE | FALSE | 1 | Hahn_only | -0.249 | 0.06615 | TRUE | FALSE |
| QDPR | 0.347216329 | 6.34106E-12 | 0.0470852878728559 | 0.875641166709834 | 1 | TRUE | FALSE | 1 | Hahn_only | 0.214 | 0.05334 | TRUE | FALSE |
| IRF7 | 0.439162334 | 0.000721134 | 0.128607857847205 | 0.87497551518488 | 1 | TRUE | FALSE | 1 | Hahn_only | 0.489 | 0.04546 | TRUE | TRUE |
| C18orf32 | 0.316010981 | 0.000357572 | 0.108946960775076 | 0.875368180742976 | 1 | TRUE | FALSE | 1 | Hahn_only | -0.048 | 0.7977 | FALSE | FALSE |
| SURF6 | 0.205127763 | 0.000105973 | 0.0530103245584258 | 0.875641166709834 | 1 | TRUE | FALSE | 1 | Hahn_only | -0.216 | 0.01158 | FALSE | TRUE |
| AC144831.1 | 0.54851473 | 0.000415605 | 0.154942549929946 | 0.875610978900379 | 1 | TRUE | FALSE | 1 | Hahn_only | | | | FALSE |
| AL355001.2 | 0.33090147 | 0.009488714 | 0.131627185582783 | 0.866658430983277 | 1 | TRUE | FALSE | 1 | Hahn_only | | | | FALSE |
| MAST2 | -0.397724899 | 3.15107E-11 | -0.0352701540275875 | 0.876169900472668 | -1 | TRUE | FALSE | 1 | Hahn_only | -0.569 | 0.000001051 | TRUE | TRUE |
| NDUFA8 | 0.175843406 | 0.000697929 | 0.0453370731141041 | 0.875610978900379 | 1 | TRUE | FALSE | 1 | Hahn_only | -0.017 | 0.9141 | FALSE | FALSE |
| ASTN2 | 0.614205724 | 0.007667011 | 0.209738975071185 | 0.868642065723079 | 1 | TRUE | FALSE | 1 | Hahn_only | 0.173 | 0.08518 | TRUE | FALSE |
| ATG4C | 0.222872667 | 0.00174037 | 0.0547314029678347 | 0.874902024580667 | 1 | TRUE | FALSE | 1 | Hahn_only | 0.438 | 0.000001548 | TRUE | TRUE |
| MFSD8 | 0.236929758 | 0.005191031 | 0.0649236634757171 | 0.87151376173526 | 1 | TRUE | FALSE | 1 | Hahn_only | -0.036 | 0.6231 | FALSE | FALSE |
| CD9 | -0.272819722 | 0.008393326 | -0.0726221906631533 | 0.869059342606225 | -1 | TRUE | FALSE | 1 | Hahn_only | 0.029 | 0.9063 | FALSE | FALSE |
| RAP1GDS1 | -0.407381059 | 1.56256E-17 | -0.0520958313018809 | 0.877617604475053 | -1 | TRUE | FALSE | 1 | Hahn_only | 0.025 | 0.6007 | FALSE | FALSE |
| CDC42EP4 | -1.256036703 | 9.19758E-57 | -0.0686737715230462 | 0.877641430159942 | -1 | TRUE | FALSE | 1 | Hahn_only | -0.987 | 1.017E-10 | TRUE | TRUE |
| KLC1 | 0.230059469 | 0.003287548 | 0.0375207186860872 | 0.874368299545796 | 1 | TRUE | FALSE | 1 | Hahn_only | -0.127 | 0.02556 | FALSE | TRUE |
| TCP1 | -0.312249915 | 2.90225E-23 | -0.0262303278644747 | 0.877701032232846 | -1 | TRUE | FALSE | 1 | Hahn_only | -0.415 | 0.009324 | TRUE | TRUE |
| PLCD3 | -0.471854095 | 0.00000195003 | -0.0543161139782371 | 0.877701032232846 | -1 | TRUE | FALSE | 1 | Hahn_only | -0.434 | 0.001348 | TRUE | TRUE |
| IRAK1 | -0.828099229 | 6.81231E-31 | -0.0591683793167056 | 0.877932089931584 | -1 | TRUE | FALSE | 1 | Hahn_only | -0.806 | 0.0005775 | TRUE | TRUE |
| GNA13 | -0.56288356 | 1.2757E-16 | -0.0446587726478262 | 0.877932089931584 | -1 | TRUE | FALSE | 1 | Hahn_only | -0.18 | 0.005964 | TRUE | TRUE |
| ZNF493 | 0.75665289 | 8.13302E-12 | 0.0515904412437267 | 0.878032611920035 | 1 | TRUE | FALSE | 1 | Hahn_only | 0.129 | 0.1393 | TRUE | FALSE |
| SLC25A32 | -0.43904908 | 8.8623E-26 | -0.0480536278618307 | 0.878360323094614 | -1 | TRUE | FALSE | 1 | Hahn_only | 0.1 | 0.1193 | FALSE | FALSE |
| CHD1 | -0.455860359 | 9.95612E-14 | -0.033596726188853 | 0.878360323094614 | -1 | TRUE | FALSE | 1 | Hahn_only | -0.232 | 0.003609 | TRUE | TRUE |
| MTHFD1 | -0.29602498 | 0.00000160763 | -0.0456440768378067 | 0.878360323094614 | -1 | TRUE | FALSE | 1 | Hahn_only | -0.242 | 0.01014 | TRUE | TRUE |
| FOXO3 | -0.767285939 | 1.38908E-21 | -0.0439480566483432 | 0.878586115332148 | -1 | TRUE | FALSE | 1 | Hahn_only | -0.762 | 1.017E-10 | TRUE | TRUE |
| INTS3 | 0.269188737 | 0.0000131797 | 0.0302475015067195 | 0.878640780054255 | 1 | TRUE | FALSE | 1 | Hahn_only | 0.372 | 0.00001049 | TRUE | TRUE |
| ISCA2 | 0.283076644 | 0.00000679677 | 0.0711001846496834 | 0.878674978656277 | 1 | TRUE | FALSE | 1 | Hahn_only | -0.081 | 0.7132 | FALSE | FALSE |
| PIGB | 0.321956644 | 0.001517905 | 0.109546578768013 | 0.87724826504417 | 1 | TRUE | FALSE | 1 | Hahn_only | 0.166 | 0.01167 | TRUE | TRUE |
| P3H3 | 0.384600105 | 0.00096023 | 0.0744862402953116 | 0.877984069242997 | 1 | TRUE | FALSE | 1 | Hahn_only | 0.225 | 0.1184 | TRUE | FALSE |
| C1QTNF6 | 0.497436467 | 0.002616083 | 0.146361863412887 | 0.876361635712612 | 1 | TRUE | FALSE | 1 | Hahn_only | 0.85 | 0.00003776 | TRUE | TRUE |
| SPRYD7 | 0.28383328 | 0.0000000750314 | 0.0436416915744267 | 0.879085887308405 | 1 | TRUE | FALSE | 1 | Hahn_only | 0.097 | 0.2339 | TRUE | FALSE |
| KHDRBS1 | 0.131628986 | 0.001478036 | 0.0249903962709853 | 0.877701032232846 | 1 | TRUE | FALSE | 1 | Hahn_only | -0.028 | 0.6062 | FALSE | FALSE |
| TRIP10 | -0.461681169 | 2.45276E-10 | -0.0465506516681967 | 0.879501897993494 | -1 | TRUE | FALSE | 1 | Hahn_only | -0.408 | 0.0000008867 | TRUE | TRUE |
| FITM2 | -0.229708757 | 0.001237844 | -0.0419852905569318 | 0.878360323094614 | -1 | TRUE | FALSE | 1 | Hahn_only | -0.246 | 0.1227 | TRUE | FALSE |
| FAM168B | -0.197869346 | 0.0000000985302 | -0.0305811960868546 | 0.879607150485627 | -1 | TRUE | FALSE | 1 | Hahn_only | -0.29 | 0.00007327 | TRUE | TRUE |
| PENK | 1.996862514 | 0.00000519628 | 0.50377289321036 | 0.879607150485627 | 1 | TRUE | FALSE | 1 | Hahn_only | | | | FALSE |
| FBXL6 | 0.571005026 | 0.00000185016 | 0.155488487860229 | 0.87987459169671 | 1 | TRUE | FALSE | 1 | Hahn_only | -0.185 | 0.219 | FALSE | FALSE |
| YIPF3 | -0.100187265 | 0.008396879 | -0.0449670447705177 | 0.871801179644019 | -1 | TRUE | FALSE | 1 | Hahn_only | -0.485 | 0.0126 | TRUE | TRUE |
| RTTN | 0.244302818 | 0.005762972 | 0.0431436137866757 | 0.874868383092148 | 1 | TRUE | FALSE | 1 | Hahn_only | 0.191 | 0.0009063 | TRUE | TRUE |

| gene | hahn_logFC | hahn_padj | meyer_logFC | meyer_FDR | direction | sig_hahn | sig_meyer | n_sig_bulk | sig_source | sc_logFC_pseudobulk | sc_adjP_pseudobulk | sc_same_direction | sc_sig_adjP_lt0.05 |
|---|---|---|---|---|---|---|---|---|---|---|---|---|---|
| GATB | 0.146801554 | 0.042423103 | 0.0668960536026365 | 0.838319059968766 | 1 | TRUE | FALSE | 1 | Hahn_only | 0.364 | 0.0000353 | TRUE | TRUE |
| EIF4A2 | 0.291203687 | 0.000000328583 | 0.0363794799771198 | 0.88083037566781 | 1 | TRUE | FALSE | 1 | Hahn_only | -0.485 | 0.000006982 | FALSE | TRUE |
| RANBP10 | 0.176098551 | 0.000967046 | 0.0408351727655045 | 0.879887094867436 | 1 | TRUE | FALSE | 1 | Hahn_only | 0.054 | 0.4222 | TRUE | FALSE |
| CSPP1 | -0.15743818 | 0.01639032 | -0.0376242516001026 | 0.864476137725004 | -1 | TRUE | FALSE | 1 | Hahn_only | -0.084 | 0.147 | TRUE | FALSE |
| DNAJC1 | -0.517088193 | 5.49948E-16 | -0.0534801666015778 | 0.880917114825612 | -1 | TRUE | FALSE | 1 | Hahn_only | -0.21 | 0.0006944 | TRUE | TRUE |
| HNRNPU | -0.08580486 | 0.030201699 | -0.0317930681334163 | 0.850728783464867 | -1 | TRUE | FALSE | 1 | Hahn_only | -0.196 | 0.001463 | TRUE | TRUE |
| NUDT5 | -0.266920834 | 0.000428265 | -0.0642072165468631 | 0.880897045189615 | -1 | TRUE | FALSE | 1 | Hahn_only | -0.328 | 0.000004295 | TRUE | TRUE |
| NAV1 | 0.412960236 | 0.000438545 | 0.0767253755667148 | 0.880917114825612 | 1 | TRUE | FALSE | 1 | Hahn_only | 0.703 | 0.0000007544 | TRUE | TRUE |
| PPP1R3F | -0.161838609 | 0.006049772 | -0.041244938034693 | 0.875368180742976 | -1 | TRUE | FALSE | 1 | Hahn_only | 0.014 | 0.8989 | FALSE | FALSE |
| PTGDS | 1.760314045 | 6.11157E-30 | 0.125845061937925 | 0.881556560564805 | 1 | TRUE | FALSE | 1 | Hahn_only | 1.552 | 0.0003655 | TRUE | TRUE |
| PTPRH | -1.198157629 | 0.0000195319 | -0.3314989117782 | 0.881661235167725 | -1 | TRUE | FALSE | 1 | Hahn_only | -0.591 | 0.01724 | TRUE | TRUE |
| RHOT1 | -0.423817096 | 1.8591E-14 | -0.035907809693737 | 0.881761363114072 | -1 | TRUE | FALSE | 1 | Hahn_only | -0.023 | 0.7984 | TRUE | FALSE |
| PARD6G | 0.589418444 | 0.0000000017965 | 0.12282172479298 | 0.882074922681413 | 1 | TRUE | FALSE | 1 | Hahn_only | 0.782 | 0.0000638 | TRUE | TRUE |
| KIF16B | -0.196581222 | 0.000355752 | -0.0307109839454112 | 0.881944550976587 | -1 | TRUE | FALSE | 1 | Hahn_only | 0 | 0.9953 | FALSE | FALSE |
| ERMAP | 0.486036131 | 1.39703E-12 | 0.0749409627385344 | 0.882731995578303 | 1 | TRUE | FALSE | 1 | Hahn_only | 0.117 | 0.2401 | TRUE | FALSE |
| PELO | -0.21824852 | 0.000000967047 | -0.0528524909823753 | 0.882861497941632 | -1 | TRUE | FALSE | 1 | Hahn_only | | | | FALSE |
| SLC12A7 | -0.178683226 | 0.037486516 | -0.0483465866498434 | 0.845597823566522 | -1 | TRUE | FALSE | 1 | Hahn_only | -0.192 | 0.1891 | TRUE | FALSE |
| AKIRIN2 | 0.138564835 | 0.028611887 | 0.055637701123201 | 0.8546297373705 | 1 | TRUE | FALSE | 1 | Hahn_only | -0.048 | 0.61 | FALSE | FALSE |
| TMOD1 | -0.122739774 | 0.018066461 | -0.0378640273801541 | 0.866160990526063 | -1 | TRUE | FALSE | 1 | Hahn_only | -0.279 | 0.02381 | TRUE | TRUE |
| ZBTB5 | -0.118433971 | 0.006503161 | -0.067352290316698 | 0.877932089931584 | -1 | TRUE | FALSE | 1 | Hahn_only | -0.062 | 0.4083 | TRUE | FALSE |
| RAE1 | 0.124909131 | 0.000596148 | 0.0531348957956491 | 0.88397726448178 | 1 | TRUE | FALSE | 1 | Hahn_only | -0.098 | 0.1498 | FALSE | FALSE |
| POLR3B | -0.139460066 | 0.021528181 | -0.0407870122704443 | 0.86331124242228 | -1 | TRUE | FALSE | 1 | Hahn_only | 0.09 | 0.2225 | FALSE | FALSE |
| LRCH4 | -0.204782346 | 0.008639804 | -0.0753552720013429 | 0.87628231452594 | -1 | TRUE | FALSE | 1 | Hahn_only | -0.46 | 0.00001535 | TRUE | TRUE |
| CYP2R1 | 0.140450438 | 0.042494142 | 0.0970903080814896 | 0.842443176500771 | 1 | TRUE | FALSE | 1 | Hahn_only | -0.08 | 0.3825 | FALSE | FALSE |
| CSF2RB | 0.601928663 | 0.002206246 | 0.163823714203862 | 0.882731995578303 | 1 | TRUE | FALSE | 1 | Hahn_only | | | | FALSE |
| CCDC3 | 0.662785748 | 0.000024091 | 0.117069344772833 | 0.884940973976661 | 1 | TRUE | FALSE | 1 | Hahn_only | 0.896 | 0.00104 | TRUE | TRUE |
| MPP6 | -0.352479819 | 0.022883691 | -0.140892315664048 | 0.862109799896442 | -1 | TRUE | FALSE | 1 | Hahn_only | 0.167 | 0.4064 | FALSE | FALSE |
| ARMCX2 | 0.684205397 | 1.34889E-23 | 0.0516503510069543 | 0.885143827620268 | 1 | TRUE | FALSE | 1 | Hahn_only | 0.699 | 0.00007161 | TRUE | TRUE |
| FGGY | 0.279907358 | 0.000348393 | 0.0592395663562197 | 0.884919681049472 | 1 | TRUE | FALSE | 1 | Hahn_only | 0.144 | 0.2277 | TRUE | FALSE |
| ENDOG | -0.212972364 | 0.036076042 | -0.0703534298412784 | 0.849222159861408 | -1 | TRUE | FALSE | 1 | Hahn_only | -0.588 | 0.1855 | TRUE | FALSE |
| CRY2 | 0.739194257 | 3.06634E-22 | 0.0484024695125339 | 0.885441911158495 | 1 | TRUE | FALSE | 1 | Hahn_only | 0.332 | 0.002307 | TRUE | TRUE |
| ADCY9 | -0.36090286 | 0.0000000288057 | -0.0256359057198456 | 0.885441911158495 | -1 | TRUE | FALSE | 1 | Hahn_only | 0.121 | 0.093 | FALSE | FALSE |
| FBXO33 | -0.284222526 | 0.0000000462883 | -0.0635246194572368 | 0.885488951280487 | -1 | TRUE | FALSE | 1 | Hahn_only | -0.101 | 0.1653 | TRUE | FALSE |
| DAND5 | 0.469440095 | 0.0000000734992 | 0.0929468666487516 | 0.885488951280487 | 1 | TRUE | FALSE | 1 | Hahn_only | 0.224 | 0.1265 | TRUE | FALSE |
| RAP1B | -0.227787194 | 0.000128781 | -0.0375257239764002 | 0.885488951280487 | -1 | TRUE | FALSE | 1 | Hahn_only | 0.026 | 0.786 | FALSE | FALSE |
| PCYT2 | -0.351843658 | 0.000545435 | -0.0666399719540844 | 0.885143827620268 | -1 | TRUE | FALSE | 1 | Hahn_only | -1.075 | 0.00435 | TRUE | TRUE |
| BTN3A1 | 1.812034334 | 6.81909E-47 | 0.059997917213699 | 0.885967241546784 | 1 | TRUE | FALSE | 1 | Hahn_only | 1.803 | 0.00000001294 | TRUE | TRUE |
| RNASE6 | -1.398019879 | 3.69211E-11 | -0.156136721422969 | 0.885967241546784 | -1 | TRUE | FALSE | 1 | Hahn_only | | | | FALSE |
| C4A | -1.109021425 | 0.00000135516 | -0.143978902306493 | 0.885967241546784 | -1 | TRUE | FALSE | 1 | Hahn_only | | | | FALSE |
| PCDHB5 | 0.595790079 | 0.00000424219 | 0.123563292004657 | 0.885967241546784 | 1 | TRUE | FALSE | 1 | Hahn_only | | | | FALSE |
| ICE1 | -0.370587637 | 1.80742E-10 | -0.0282117477985133 | 0.886103523495222 | -1 | TRUE | FALSE | 1 | Hahn_only | -0.092 | 0.03259 | TRUE | TRUE |
| NPAT | -0.381241808 | 2.69689E-10 | -0.0329200688949872 | 0.886183726088066 | -1 | TRUE | FALSE | 1 | Hahn_only | -0.004 | 0.9607 | TRUE | FALSE |
| UBAP1L | 0.968629907 | 0.0000000469742 | 0.0572490216805522 | 0.886183726088066 | 1 | TRUE | FALSE | 1 | Hahn_only | 0.165 | 0.1961 | TRUE | FALSE |
| PHF2 | -0.205631644 | 0.000000846334 | -0.0331986243961361 | 0.886183726088066 | -1 | TRUE | FALSE | 1 | Hahn_only | -0.175 | 0.001958 | TRUE | TRUE |
| SERBP1P1 | -0.366956034 | 0.00000255187 | -0.225315031621732 | 0.886183726088066 | -1 | TRUE | FALSE | 1 | Hahn_only | | | | FALSE |
| FAM53B | 0.193305216 | 0.037447874 | 0.0813425587375729 | 0.848799863695445 | 1 | TRUE | FALSE | 1 | Hahn_only | 0.302 | 0.007046 | TRUE | TRUE |
| IKBIP | -0.303505243 | 0.003620531 | -0.0999477820561542 | 0.882731995578303 | -1 | TRUE | FALSE | 1 | Hahn_only | 0.306 | 0.01334 | FALSE | TRUE |
| TMEM214 | -0.333472848 | 1.19779E-13 | -0.0480588757834872 | 0.886635978808967 | -1 | TRUE | FALSE | 1 | Hahn_only | -0.263 | 0.03891 | TRUE | TRUE |
| AC024293.1 | -0.329482183 | 0.00084497 | -0.113164864546983 | 0.886183726088066 | -1 | TRUE | FALSE | 1 | Hahn_only | | | | FALSE |
| PPP4R3B | -0.213691423 | 0.000000181185 | -0.0262249322139866 | 0.887063333682914 | -1 | TRUE | FALSE | 1 | Hahn_only | -0.107 | 0.02067 | TRUE | TRUE |
| LIG4 | -0.208256302 | 0.000428701 | -0.0383836414683606 | 0.886635978808967 | -1 | TRUE | FALSE | 1 | Hahn_only | 0.653 | 0.00006401 | FALSE | TRUE |
| CD2AP | -0.486279095 | 5.3845E-17 | -0.0304641337258354 | 0.887199500300693 | -1 | TRUE | FALSE | 1 | Hahn_only | 0.156 | 0.08247 | FALSE | FALSE |
| CARD6 | -0.676379568 | 3.41429E-16 | -0.0656706136939166 | 0.887199500300693 | -1 | TRUE | FALSE | 1 | Hahn_only | -0.485 | 0.001176 | TRUE | TRUE |
| ZBTB44 | -0.453911416 | 2.86013E-10 | -0.0309067518698298 | 0.887199500300693 | -1 | TRUE | FALSE | 1 | Hahn_only | 0.051 | 0.439 | FALSE | FALSE |
| C3AR1 | -1.159879716 | 0.0000000131594 | -0.166800220259391 | 0.887199500300693 | -1 | TRUE | FALSE | 1 | Hahn_only | -0.674 | 0.01445 | TRUE | TRUE |
| MTA3 | 0.1574474 | 0.00000223923 | 0.0382396579179739 | 0.887199500300693 | 1 | TRUE | FALSE | 1 | Hahn_only | 0.139 | 0.001515 | TRUE | TRUE |

| gene | hahn_logFC | hahn_padj | meyer_logFC | meyer_FDR | direction | sig_hahn | sig_meyer | n_sig_bulk | sig_source | sc_logFC_pseudobulk | sc_adjP_pseudobulk | sc_same_direction | sc_sig_adjP_lt0.05 |
|---|---|---|---|---|---|---|---|---|---|---|---|---|---|
| LIFR | -0.872174303 | 1.79299E-16 | -0.0700156153726628 | 0.887666736564643 | -1 | TRUE | FALSE | 1 | Hahn_only | 0.06 | 0.7071 | FALSE | FALSE |
| CD63 | -0.440200654 | 1.61982E-10 | -0.0459786302436485 | 0.887666736564643 | -1 | TRUE | FALSE | 1 | Hahn_only | -0.619 | 0.0007108 | TRUE | TRUE |
| TEX10 | -0.270682349 | 9.12987E-10 | -0.0546965150968289 | 0.887666736564643 | -1 | TRUE | FALSE | 1 | Hahn_only | -0.248 | 0.0004973 | TRUE | TRUE |
| NOX4 | -1.238132155 | 0.0000000324639 | -0.204409564245239 | 0.887666736564643 | -1 | TRUE | FALSE | 1 | Hahn_only | -0.919 | 0.005772 | TRUE | TRUE |
| ERVMER34-1 | -1.140551147 | 0.00000261947 | -0.137376750480962 | 0.887666736564643 | -1 | TRUE | FALSE | 1 | Hahn_only | -0.209 | 0.3625 | TRUE | FALSE |
| ZNF561-AS1 | 0.189541324 | 0.010553666 | 0.0959571871978347 | 0.877118807569711 | 1 | TRUE | FALSE | 1 | Hahn_only | -0.018 | 0.8264 | FALSE | FALSE |
| NIF3L1 | -0.141963651 | 0.0000785358 | -0.0649059743928956 | 0.887666736564643 | -1 | TRUE | FALSE | 1 | Hahn_only | -0.116 | 0.3178 | TRUE | FALSE |
| ZBTB24 | -0.279844907 | 0.0000000178912 | -0.0501238154927423 | 0.887818987379563 | -1 | TRUE | FALSE | 1 | Hahn_only | -0.237 | 0.01219 | TRUE | TRUE |
| ALOX5AP | -1.383652962 | 3.94309E-10 | -0.210679884075115 | 0.888056607186539 | -1 | TRUE | FALSE | 1 | Hahn_only | -0.712 | 0.0106 | TRUE | TRUE |
| MMP15 | 0.34122113 | 0.002613237 | 0.0634111517744194 | 0.885488951280487 | 1 | TRUE | FALSE | 1 | Hahn_only | 0.627 | 0.00003444 | TRUE | TRUE |
| NAGLU | -0.312774612 | 0.0000601988 | -0.074712008767008 | 0.88810623104654 | -1 | TRUE | FALSE | 1 | Hahn_only | -0.415 | 0.00001035 | TRUE | TRUE |
| ZBTB2 | -0.492031238 | 3.75797E-19 | -0.0867239422646418 | 0.888216845705416 | -1 | TRUE | FALSE | 1 | Hahn_only | -0.14 | 0.1045 | TRUE | FALSE |
| TUBBP1 | -0.522600327 | 0.002140507 | -0.221584182281105 | 0.886183726088066 | -1 | TRUE | FALSE | 1 | Hahn_only | | | | FALSE |
| ZBTB42 | -0.684016167 | 2.49834E-17 | -0.0954227284997939 | 0.888329606456064 | -1 | TRUE | FALSE | 1 | Hahn_only | | | | FALSE |
| GNA12 | -0.316592926 | 1.42267E-11 | -0.0335393329615535 | 0.888415130361863 | -1 | TRUE | FALSE | 1 | Hahn_only | -0.144 | 0.02664 | TRUE | TRUE |
| COL4A6 | 0.20022471 | 0.02974473 | 0.0855478540237831 | 0.858675705802047 | 1 | TRUE | FALSE | 1 | Hahn_only | 0.258 | 0.2702 | TRUE | FALSE |
| MRPL30 | 0.096856099 | 0.047280439 | 0.0675375869682759 | 0.841181051130893 | 1 | TRUE | FALSE | 1 | Hahn_only | | | | FALSE |
| C19orf44 | 0.257342666 | 0.002411782 | 0.0708595178374776 | 0.886183726088066 | 1 | TRUE | FALSE | 1 | Hahn_only | 0.275 | 0.005165 | TRUE | TRUE |
| C7orf31 | -0.420045015 | 0.000486611 | -0.202081530947893 | 0.888216845705416 | -1 | TRUE | FALSE | 1 | Hahn_only | 0.19 | 0.1088 | FALSE | FALSE |
| CALCOCO2 | -0.554781403 | 3.65772E-23 | -0.0456670902579212 | 0.8887219364097 | -1 | TRUE | FALSE | 1 | Hahn_only | -0.712 | 2.841E-10 | TRUE | TRUE |
| UBN1 | -0.797741543 | 3.2714E-28 | -0.0285059731163882 | 0.8887219364097 | -1 | TRUE | FALSE | 1 | Hahn_only | -0.561 | 0.00000001391 | TRUE | TRUE |
| ZBTB21 | -0.850168992 | 1.00114E-14 | -0.0732849242261303 | 0.8887219364097 | -1 | TRUE | FALSE | 1 | Hahn_only | -0.354 | 0.03848 | TRUE | TRUE |
| ARHGAP26 | -0.500276857 | 1.67652E-14 | -0.0394410957532554 | 0.8887219364097 | -1 | TRUE | FALSE | 1 | Hahn_only | -0.28 | 0.0004757 | TRUE | TRUE |
| PTK2 | -0.196597584 | 0.00000000715375 | -0.0232708015360948 | 0.8887219364097 | -1 | TRUE | FALSE | 1 | Hahn_only | 0.133 | 0.05647 | FALSE | FALSE |
| TPRKB | -0.300566575 | 0.000000193082 | -0.0600684004961419 | 0.8887219364097 | -1 | TRUE | FALSE | 1 | Hahn_only | 0.299 | 0.0006224 | FALSE | TRUE |
| PRKAB2 | 0.498553452 | 0.000000379532 | 0.058268122143571 | 0.8887219364097 | 1 | TRUE | FALSE | 1 | Hahn_only | 0.308 | 0.0007078 | TRUE | TRUE |
| SETBP1 | -0.437424498 | 0.000000782484 | -0.0533537944389959 | 0.8887219364097 | -1 | TRUE | FALSE | 1 | Hahn_only | 0.351 | 0.02679 | FALSE | TRUE |
| ZNF117 | 0.666641739 | 0.0000176591 | 0.0709460687557424 | 0.8887219364097 | 1 | TRUE | FALSE | 1 | Hahn_only | 0.107 | 0.6923 | TRUE | FALSE |
| NEURL4 | -0.236646254 | 0.0000317788 | -0.0371899447817682 | 0.8887219364097 | -1 | TRUE | FALSE | 1 | Hahn_only | 0.027 | 0.792 | FALSE | FALSE |
| GPR27 | 1.125423933 | 2.17493E-13 | 0.0882212380167465 | 0.888754575344808 | 1 | TRUE | FALSE | 1 | Hahn_only | | | | FALSE |
| MPP2 | -0.442994819 | 0.000000832768 | -0.0732889594161523 | 0.888754575344808 | -1 | TRUE | FALSE | 1 | Hahn_only | -0.28 | 0.102 | TRUE | FALSE |
| CUEDC2 | 0.193649567 | 0.000102927 | 0.0372194400061325 | 0.8887219364097 | 1 | TRUE | FALSE | 1 | Hahn_only | -0.073 | 0.2893 | FALSE | FALSE |
| GUSBP1 | -0.155237007 | 0.03488494 | -0.0603492361781344 | 0.854103900941178 | -1 | TRUE | FALSE | 1 | Hahn_only | | | | FALSE |
| BLOC1S4 | 0.235672549 | 0.00036193 | 0.0763445895309275 | 0.8887219364097 | 1 | TRUE | FALSE | 1 | Hahn_only | | | | FALSE |
| MEDAG | -1.35326107 | 3.12604E-15 | -0.239541176212097 | 0.889195043192831 | -1 | TRUE | FALSE | 1 | Hahn_only | -0.694 | 0.01684 | TRUE | TRUE |
| ZSCAN30 | 0.399976935 | 0.000000997567 | 0.0318929329203985 | 0.889195043192831 | 1 | TRUE | FALSE | 1 | Hahn_only | 0.179 | 0.01332 | TRUE | TRUE |
| GDI2 | -0.247559118 | 9.51686E-11 | -0.0371179494790285 | 0.889214547869264 | -1 | TRUE | FALSE | 1 | Hahn_only | -0.208 | 0.002098 | TRUE | TRUE |
| DNAJC17 | 0.412823473 | 1.15157E-12 | 0.0442536240355971 | 0.889273823918023 | 1 | TRUE | FALSE | 1 | Hahn_only | 0.061 | 0.1922 | TRUE | FALSE |
| RPS6KC1 | -0.257827565 | 5.60588E-12 | -0.031562789729116 | 0.889273823918023 | -1 | TRUE | FALSE | 1 | Hahn_only | | | | FALSE |
| CHCHD10 | 0.390268116 | 0.000000811563 | 0.0402286742770213 | 0.889340047771322 | 1 | TRUE | FALSE | 1 | Hahn_only | -0.368 | 0.02763 | FALSE | TRUE |
| PLA2G12A | -0.377063986 | 1.46047E-12 | -0.0370533051441093 | 0.889347146338445 | -1 | TRUE | FALSE | 1 | Hahn_only | -0.192 | 0.07211 | TRUE | FALSE |
| CYFIP2 | -0.212432019 | 0.049616364 | -0.073044685567725 | 0.840007166120513 | -1 | TRUE | FALSE | 1 | Hahn_only | 0.264 | 0.08031 | FALSE | FALSE |
| MIA3 | -0.359571417 | 8.91917E-15 | -0.0271111778373303 | 0.889659480308869 | -1 | TRUE | FALSE | 1 | Hahn_only | -0.072 | 0.1763 | TRUE | FALSE |
| LY6E | 0.265641535 | 0.032617847 | 0.128429471953811 | 0.857341111052528 | 1 | TRUE | FALSE | 1 | Hahn_only | 0.379 | 0.169 | TRUE | FALSE |
| LRBA | -0.222923291 | 0.009513971 | -0.0299349594070088 | 0.881010797964987 | -1 | TRUE | FALSE | 1 | Hahn_only | 0.152 | 0.02805 | FALSE | TRUE |
| ZNF233 | 0.168353628 | 0.021044166 | 0.0688857310653892 | 0.869519364889121 | 1 | TRUE | FALSE | 1 | Hahn_only | 0.357 | 0.003462 | TRUE | TRUE |
| KMT5C | 1.013260908 | 9.63824E-22 | 0.0745053008754488 | 0.890576273191388 | 1 | TRUE | FALSE | 1 | Hahn_only | 0.383 | 0.00128 | TRUE | TRUE |
| DECR2 | 0.461684473 | 0.0000000257579 | 0.106072831268084 | 0.890576273191388 | 1 | TRUE | FALSE | 1 | Hahn_only | -0.054 | 0.7961 | FALSE | FALSE |
| LRRC27 | 0.363477618 | 0.00000172711 | 0.0641726974303016 | 0.890576273191388 | 1 | TRUE | FALSE | 1 | Hahn_only | 0.351 | 0.0008437 | TRUE | TRUE |
| SLC17A5 | -0.313918046 | 0.00000524606 | -0.0724681955448291 | 0.890576273191388 | -1 | TRUE | FALSE | 1 | Hahn_only | -0.294 | 0.001229 | TRUE | TRUE |
| COL9A3 | 1.033714811 | 0.00000701909 | 0.13118968977881 | 0.890576273191388 | 1 | TRUE | FALSE | 1 | Hahn_only | | | | FALSE |
| MIR22HG | -0.388612287 | 0.0000601001 | -0.0770218801133021 | 0.890576273191388 | -1 | TRUE | FALSE | 1 | Hahn_only | -1.118 | 0.000003094 | TRUE | TRUE |
| ZNF658B | 0.407381062 | 0.005966923 | 0.104047071047357 | 0.884940973976661 | 1 | TRUE | FALSE | 1 | Hahn_only | | | | FALSE |
| GGA3 | 0.101435302 | 0.009250537 | 0.0374255908326063 | 0.881661235167725 | 1 | TRUE | FALSE | 1 | Hahn_only | -0.12 | 0.01182 | FALSE | TRUE |
| SMPDL3A | -0.191480767 | 0.015512411 | -0.0982800856950562 | 0.875610978900379 | -1 | TRUE | FALSE | 1 | Hahn_only | -0.171 | 0.1576 | TRUE | FALSE |
| CCSER1 | 0.40042092 | 0.0000102711 | 0.0556153149522479 | 0.891169655542127 | 1 | TRUE | FALSE | 1 | Hahn_only | 0.5 | 0.002545 | TRUE | TRUE |

| gene | hahn_logFC | hahn_padj | meyer_logFC | meyer_FDR | direction | sig_hahn | sig_meyer | n_sig_bulk | sig_source | sc_logFC_pseudobulk | sc_adjP_pseudobulk | sc_same_direction | sc_sig_adjP_lt0.05 |
|---|---|---|---|---|---|---|---|---|---|---|---|---|---|
| ANOS1 | 0.432020221 | 0.000131422 | 0.049664409571712 | 0.891169655542127 | 1 | TRUE | FALSE | 1 | Hahn_only | 0.892 | 0.0000006755 | TRUE | TRUE |
| PRMT1 | 0.107067936 | 0.017018677 | 0.0360284634534074 | 0.87440725497489 | 1 | TRUE | FALSE | 1 | Hahn_only | -0.022 | 0.8605 | FALSE | FALSE |
| UCK1 | -0.174413 | 0.002705874 | -0.0390308181455337 | 0.8887219364097 | -1 | TRUE | FALSE | 1 | Hahn_only | -0.133 | 0.4016 | TRUE | FALSE |
| FAM160B1 | -0.309688323 | 2.88476E-10 | -0.0329572053051095 | 0.891489723795217 | -1 | TRUE | FALSE | 1 | Hahn_only | -0.282 | 0.0002137 | TRUE | TRUE |
| SLC52A2 | -0.375729947 | 0.0000286967 | -0.117983279802486 | 0.891489723795217 | -1 | TRUE | FALSE | 1 | Hahn_only | -0.395 | 0.05791 | TRUE | FALSE |
| FNBP1L | -0.170421873 | 0.002644027 | -0.0394352546933405 | 0.889273823918023 | -1 | TRUE | FALSE | 1 | Hahn_only | 0.128 | 0.2013 | FALSE | FALSE |
| SRGN | -0.938266763 | 6.06484E-12 | -0.0741356371147994 | 0.892291095134529 | -1 | TRUE | FALSE | 1 | Hahn_only | -0.576 | 0.03813 | TRUE | TRUE |
| GTF2IP13 | 0.992815658 | 1.32261E-11 | 0.11706935686383 | 0.892322870173154 | 1 | TRUE | FALSE | 1 | Hahn_only | | | | FALSE |
| AC007318.1 | -0.097648886 | 0.035183527 | -0.0862006493417231 | 0.857341111052528 | -1 | TRUE | FALSE | 1 | Hahn_only | | | | FALSE |
| GLB1L | 0.255812119 | 0.029956836 | 0.15093084395692 | 0.86265621473507 | 1 | TRUE | FALSE | 1 | Hahn_only | 0.013 | 0.9429 | TRUE | FALSE |
| GALK1 | -0.579968821 | 2.80448E-11 | -0.0721742491498107 | 0.892688063268839 | -1 | TRUE | FALSE | 1 | Hahn_only | 0.226 | 0.4342 | FALSE | FALSE |
| PAK1IP1 | -0.217502376 | 0.002068097 | -0.0676760538882713 | 0.890635483690361 | -1 | TRUE | FALSE | 1 | Hahn_only | -0.017 | 0.8907 | TRUE | FALSE |
| STXBP3 | -0.136361302 | 0.001671794 | -0.0308487721664839 | 0.891169655542127 | -1 | TRUE | FALSE | 1 | Hahn_only | -0.043 | 0.5248 | TRUE | FALSE |
| PI4K2B | -0.382114329 | 0.000171526 | -0.149261914635453 | 0.892714185073141 | -1 | TRUE | FALSE | 1 | Hahn_only | -0.038 | 0.6346 | TRUE | FALSE |
| EPHA7 | 0.38175564 | 0.005447926 | 0.232633313635168 | 0.88748123864854 | 1 | TRUE | FALSE | 1 | Hahn_only | 0.669 | 0.002767 | TRUE | TRUE |
| PHC1P1 | -0.620834959 | 0.004231471 | -0.116869040659367 | 0.889273823918023 | -1 | TRUE | FALSE | 1 | Hahn_only | | | | FALSE |
| RBKS | 0.591357031 | 0.00000000890237 | 0.0897081316869868 | 0.893657898477538 | 1 | TRUE | FALSE | 1 | Hahn_only | 0.238 | 0.02274 | TRUE | TRUE |
| EIF1B | -0.181081282 | 0.016714757 | -0.0528156694909812 | 0.877556043667082 | -1 | TRUE | FALSE | 1 | Hahn_only | -0.712 | 0.003328 | TRUE | TRUE |
| SPACA9 | 1.073221896 | 1.27757E-23 | 0.103837479791011 | 0.89454080219603 | 1 | TRUE | FALSE | 1 | Hahn_only | 0.521 | 0.001553 | TRUE | TRUE |
| SHB | 0.390412215 | 0.000851005 | 0.0827321998431958 | 0.893897640987313 | 1 | TRUE | FALSE | 1 | Hahn_only | 0.537 | 0.0005563 | TRUE | TRUE |
| MSH2 | 0.418803151 | 8.89921E-15 | 0.0447376627385635 | 0.894889214202542 | 1 | TRUE | FALSE | 1 | Hahn_only | 0.723 | 9.388E-11 | TRUE | TRUE |
| SOCS2-AS1 | 0.641593714 | 0.001165868 | 0.141661820952039 | 0.893728593997029 | 1 | TRUE | FALSE | 1 | Hahn_only | 0.258 | 0.07765 | TRUE | FALSE |
| PAXIP1-AS1 | 0.578010064 | 5.84482E-12 | 0.0943123676340891 | 0.895287125542436 | 1 | TRUE | FALSE | 1 | Hahn_only | -0.188 | 0.1545 | FALSE | FALSE |
| RRAD | 0.526309915 | 0.00100314 | 0.0911602887674805 | 0.89454080219603 | 1 | TRUE | FALSE | 1 | Hahn_only | -0.011 | 0.9668 | FALSE | FALSE |
| FPGS | -0.135564685 | 0.032260314 | -0.0545614236447943 | 0.863290966877298 | -1 | TRUE | FALSE | 1 | Hahn_only | -0.694 | 1.05E-10 | TRUE | TRUE |
| CEP192 | 0.21131515 | 0.014721532 | 0.0413128214656238 | 0.881010797964987 | 1 | TRUE | FALSE | 1 | Hahn_only | 0.209 | 0.00183 | TRUE | TRUE |
| SLC44A2 | 0.139375789 | 0.005387407 | 0.0373792323190803 | 0.890490810755428 | 1 | TRUE | FALSE | 1 | Hahn_only | 0.041 | 0.589 | TRUE | FALSE |
| ADAMTS1 | -1.203447885 | 2.02871E-12 | -0.127701767451395 | 0.895907186719519 | -1 | TRUE | FALSE | 1 | Hahn_only | -0.671 | 0.0514 | TRUE | FALSE |
| SURF4 | -0.274686584 | 4.76578E-12 | -0.0339051832460364 | 0.895907186719519 | -1 | TRUE | FALSE | 1 | Hahn_only | -0.434 | 0.01268 | TRUE | TRUE |
| SH3RF1 | -0.585183004 | 5.83982E-12 | -0.0562051198192924 | 0.895983408763313 | -1 | TRUE | FALSE | 1 | Hahn_only | -0.317 | 0.01142 | TRUE | TRUE |
| CEBPB | -0.773717914 | 9.20115E-11 | -0.0603826682373657 | 0.895989980453304 | -1 | TRUE | FALSE | 1 | Hahn_only | -2.501 | 0.00000003327 | TRUE | TRUE |
| GNPDA1 | 0.115389601 | 0.032678616 | 0.0575057988150931 | 0.863472189171311 | 1 | TRUE | FALSE | 1 | Hahn_only | -0.108 | 0.1563 | FALSE | FALSE |
| CPNE3 | -0.250379687 | 0.000918245 | -0.0302277663788821 | 0.895287125542436 | -1 | TRUE | FALSE | 1 | Hahn_only | 0.01 | 0.9454 | FALSE | FALSE |
| FAM122C | 0.288915094 | 0.008706245 | 0.0691248098740807 | 0.887666736564643 | 1 | TRUE | FALSE | 1 | Hahn_only | 0.101 | 0.4112 | TRUE | FALSE |
| DHX40 | -0.096955488 | 0.019369119 | -0.0346170258304645 | 0.877118807569711 | -1 | TRUE | FALSE | 1 | Hahn_only | 0.07 | 0.3979 | FALSE | FALSE |
| DNTTIP2 | -0.350652722 | 8.8447E-18 | -0.0340177719062486 | 0.896580968805231 | -1 | TRUE | FALSE | 1 | Hahn_only | -0.267 | 0.009029 | TRUE | TRUE |
| ZNF529 | 0.139564361 | 0.018066461 | 0.0467204957635821 | 0.878798232513344 | 1 | TRUE | FALSE | 1 | Hahn_only | 0.02 | 0.7729 | TRUE | FALSE |
| GDI1 | -0.193676601 | 0.00000374678 | -0.0318869845581689 | 0.896884081573398 | -1 | TRUE | FALSE | 1 | Hahn_only | -0.11 | 0.3759 | TRUE | FALSE |
| KRT8P12 | -0.22332341 | 0.00927215 | -0.0623044544784163 | 0.887666736564643 | -1 | TRUE | FALSE | 1 | Hahn_only | | | | FALSE |
| MARK3 | -1.017475687 | 1.63957E-47 | -0.0341343863216021 | 0.89694908727485 | -1 | TRUE | FALSE | 1 | Hahn_only | -0.662 | 0.00000001674 | TRUE | TRUE |
| ABCG2 | 0.795304478 | 0.0000195319 | 0.145259991655571 | 0.89694908727485 | 1 | TRUE | FALSE | 1 | Hahn_only | 0.531 | 0.03095 | TRUE | TRUE |
| AC097359.2 | 0.907817986 | 0.0000000381697 | 0.096491239998157 | 0.897095630112572 | 1 | TRUE | FALSE | 1 | Hahn_only | | | | FALSE |
| MPZL1 | -0.528476144 | 9.42808E-11 | -0.0480037113168377 | 0.89711987962034 | -1 | TRUE | FALSE | 1 | Hahn_only | -0.318 | 0.005721 | TRUE | TRUE |
| YARS2 | 0.260887194 | 0.000045981 | 0.0532297651242075 | 0.897095630112572 | 1 | TRUE | FALSE | 1 | Hahn_only | 0.032 | 0.5682 | TRUE | FALSE |
| ARPC4 | -0.241521516 | 0.000369221 | -0.0778683150962032 | 0.896795963363471 | -1 | TRUE | FALSE | 1 | Hahn_only | -0.109 | 0.3182 | TRUE | FALSE |
| PDSS2 | -0.162020837 | 0.001802641 | -0.0371591031536972 | 0.895390315940171 | -1 | TRUE | FALSE | 1 | Hahn_only | 0.081 | 0.06744 | FALSE | FALSE |
| CTSC | -0.704901612 | 0.000029876 | -0.102793893399019 | 0.897240398429509 | -1 | TRUE | FALSE | 1 | Hahn_only | -0.24 | 0.2562 | TRUE | FALSE |
| CRELD1 | 0.269549388 | 0.000641717 | 0.0415560404030626 | 0.89703237210541 | 1 | TRUE | FALSE | 1 | Hahn_only | 0.551 | 0.00001109 | TRUE | TRUE |
| AC093157.1 | 0.555455429 | 0.00000000511421 | 0.0743850271257786 | 0.897787768139233 | 1 | TRUE | FALSE | 1 | Hahn_only | 0.432 | 0.00001689 | TRUE | TRUE |
| BEND7 | -0.304186758 | 0.00000345917 | -0.0410613293157774 | 0.897936355015897 | -1 | TRUE | FALSE | 1 | Hahn_only | 0.123 | 0.09497 | FALSE | FALSE |
| PRIMPOL | 0.197266246 | 0.00142967 | 0.0608914365993888 | 0.896795963363471 | 1 | TRUE | FALSE | 1 | Hahn_only | 0.385 | 0.0000008403 | TRUE | TRUE |
| ABCB7 | -0.138693684 | 0.002878937 | -0.0303172341614168 | 0.895725328977421 | -1 | TRUE | FALSE | 1 | Hahn_only | -0.262 | 0.0005886 | TRUE | TRUE |
| FAM81B | 2.275025507 | 0.00000000440305 | 0.228301902969694 | 0.898623255786883 | 1 | TRUE | FALSE | 1 | Hahn_only | 1.299 | 0.00008957 | TRUE | TRUE |
| VEGFC | 0.375353621 | 0.003026682 | 0.0916272532724185 | 0.895907186719519 | 1 | TRUE | FALSE | 1 | Hahn_only | 0.988 | 0.001422 | TRUE | TRUE |
| BRF2 | 0.140807682 | 0.003338482 | 0.0490121260000577 | 0.895725328977421 | 1 | TRUE | FALSE | 1 | Hahn_only | 0.038 | 0.755 | TRUE | FALSE |
| ECE1 | -0.495855691 | 1.12189E-17 | -0.0326251188891119 | 0.899283788545642 | -1 | TRUE | FALSE | 1 | Hahn_only | -0.324 | 0.00733 | TRUE | TRUE |

| gene | hahn_logFC | hahn_padj | meyer_logFC | meyer_FDR | direction | sig_hahn | sig_meyer | n_sig_bulk | sig_source | sc_logFC_pseudobulk | sc_adjP_pseudobulk | sc_same_direction | sc_sig_adjP_lt0.05 |
|---|---|---|---|---|---|---|---|---|---|---|---|---|---|
| PHLDB2 | 0.503957269 | 0.00000000874737 | 0.0418211532307082 | 0.899283788545642 | 1 | TRUE | FALSE | 1 | Hahn_only | 0.559 | 0.000001404 | TRUE | TRUE |
| PRKRA | -0.188192084 | 0.00000269654 | -0.0321444412941498 | 0.899283788545642 | -1 | TRUE | FALSE | 1 | Hahn_only | -0.038 | 0.6166 | TRUE | FALSE |
| RAPGEF1 | -0.372264978 | 0.0000000037589 | -0.0340657812641269 | 0.899329458804643 | -1 | TRUE | FALSE | 1 | Hahn_only | 0.197 | 0.1748 | FALSE | FALSE |
| AC131212.3 | -0.646979169 | 0.0000265881 | -0.0681244945636255 | 0.899329458804643 | -1 | TRUE | FALSE | 1 | Hahn_only | | | | FALSE |
| KIF3C | 0.378371411 | 0.000133469 | 0.0883311695682329 | 0.899283788545642 | 1 | TRUE | FALSE | 1 | Hahn_only | 0.533 | 0.0003541 | TRUE | TRUE |
| NOL3 | 0.189314819 | 0.002378385 | 0.0365177205989385 | 0.897095630112572 | 1 | TRUE | FALSE | 1 | Hahn_only | 0.061 | 0.6073 | TRUE | FALSE |
| BAZ1B | -0.311588139 | 0.00000000184706 | -0.02170674402632 | 0.899844998593295 | -1 | TRUE | FALSE | 1 | Hahn_only | -0.191 | 0.00005091 | TRUE | TRUE |
| PRX | -0.436173809 | 0.00000365889 | -0.127808574968262 | 0.899867417877916 | -1 | TRUE | FALSE | 1 | Hahn_only | -0.165 | 0.3833 | TRUE | FALSE |
| TAF1B | -0.286158087 | 0.000584833 | -0.0754546619971412 | 0.89946979594156 | -1 | TRUE | FALSE | 1 | Hahn_only | 0.13 | 0.1654 | FALSE | FALSE |
| DDX5 | -0.155577901 | 0.001948307 | -0.0229613782995808 | 0.898208691891053 | -1 | TRUE | FALSE | 1 | Hahn_only | -0.014 | 0.8778 | TRUE | FALSE |
| GRWD1 | -0.375398697 | 0.00000000305194 | -0.0487074020097725 | 0.900189011600454 | -1 | TRUE | FALSE | 1 | Hahn_only | -0.703 | 0.02409 | TRUE | TRUE |
| TCEAL8 | 0.325847112 | 2.35239E-12 | 0.0306444467767458 | 0.900497889074436 | 1 | TRUE | FALSE | 1 | Hahn_only | | | | FALSE |
| GNRH1 | 1.072474056 | 1.6115E-11 | 0.14065266153427 | 0.900518971868447 | 1 | TRUE | FALSE | 1 | Hahn_only | -0.025 | 0.8199 | FALSE | FALSE |
| DPY19L2 | 0.403531438 | 0.000433381 | 0.0416496274936067 | 0.900273181134884 | 1 | TRUE | FALSE | 1 | Hahn_only | 0.187 | 0.4359 | TRUE | FALSE |
| LINC00888 | 0.504097193 | 0.000000101708 | 0.0726139602832592 | 0.90070763003176 | 1 | TRUE | FALSE | 1 | Hahn_only | | | | FALSE |
| BZW2 | 0.172684425 | 0.002798123 | 0.0349941785035906 | 0.897936355015897 | 1 | TRUE | FALSE | 1 | Hahn_only | -0.032 | 0.8471 | FALSE | FALSE |
| NENF | 0.241277784 | 0.001075117 | 0.0343202917534401 | 0.899793195596327 | 1 | TRUE | FALSE | 1 | Hahn_only | 0.061 | 0.6146 | TRUE | FALSE |
| RPS6KA4 | -0.165903512 | 0.0003499 | -0.0534912268053387 | 0.900587149086051 | -1 | TRUE | FALSE | 1 | Hahn_only | | | | FALSE |
| MBIP | 0.118185248 | 0.039458073 | 0.0657079745067125 | 0.861546328812823 | 1 | TRUE | FALSE | 1 | Hahn_only | 0.139 | 0.01723 | TRUE | TRUE |
| ANAPC1 | -0.327418326 | 0.0000000553178 | -0.0335542508482554 | 0.901153749406112 | -1 | TRUE | FALSE | 1 | Hahn_only | 0.087 | 0.1209 | FALSE | FALSE |
| GOLM1 | 0.399700855 | 0.000124932 | 0.0869580656525787 | 0.901153749406112 | 1 | TRUE | FALSE | 1 | Hahn_only | 0.249 | 0.02077 | TRUE | TRUE |
| MYZAP | 0.632056489 | 1.363E-21 | 0.0569552177191332 | 0.901355934517253 | 1 | TRUE | FALSE | 1 | Hahn_only | | | | FALSE |
| AL021707.2 | 0.310463653 | 0.011941652 | 0.094000416137629 | 0.889420865430977 | 1 | TRUE | FALSE | 1 | Hahn_only | 0.183 | 0.2008 | TRUE | FALSE |
| HULC | 0.741294285 | 0.000000096599 | 0.21107332966254 | 0.901433578175922 | 1 | TRUE | FALSE | 1 | Hahn_only | 0.306 | 0.04738 | TRUE | TRUE |
| GOLGA5 | -0.291577053 | 3.44798E-17 | -0.0292773736935427 | 0.901803689585646 | -1 | TRUE | FALSE | 1 | Hahn_only | 0.045 | 0.4723 | FALSE | FALSE |
| MED18 | 0.16771012 | 0.002575295 | 0.108121094381617 | 0.899283788545642 | 1 | TRUE | FALSE | 1 | Hahn_only | -0.028 | 0.9108 | FALSE | FALSE |
| STOM | -0.47802027 | 2.66261E-11 | -0.0314575597329538 | 0.902125619632429 | -1 | TRUE | FALSE | 1 | Hahn_only | -0.017 | 0.9347 | TRUE | FALSE |
| NT5DC3 | -0.607359784 | 4.69823E-11 | -0.0608026659335737 | 0.902187141638239 | -1 | TRUE | FALSE | 1 | Hahn_only | -0.396 | 0.004665 | TRUE | TRUE |
| C1orf216 | -0.134578868 | 0.011494856 | -0.0622708932092621 | 0.891169655542127 | -1 | TRUE | FALSE | 1 | Hahn_only | -0.437 | 0.01734 | TRUE | TRUE |
| IL18R1 | -2.305077191 | 2.44157E-45 | -0.134422634632715 | 0.902831631192354 | -1 | TRUE | FALSE | 1 | Hahn_only | -1.619 | 0.00000001512 | TRUE | TRUE |
| SLC12A9 | 0.260553832 | 0.003577147 | 0.0583339461228948 | 0.899283788545642 | 1 | TRUE | FALSE | 1 | Hahn_only | 0.224 | 0.008435 | TRUE | TRUE |
| CHCHD6 | 0.207706805 | 0.032872911 | 0.0753736724526187 | 0.870358220938807 | 1 | TRUE | FALSE | 1 | Hahn_only | 0.285 | 0.001528 | TRUE | TRUE |
| PABPC4 | -0.216227515 | 0.001298271 | -0.0335686298961802 | 0.902245883940175 | -1 | TRUE | FALSE | 1 | Hahn_only | -0.659 | 0.000003784 | TRUE | TRUE |
| TPCN1 | 0.324145743 | 0.0000027747 | 0.0302364836825891 | 0.903791957661345 | 1 | TRUE | FALSE | 1 | Hahn_only | 0.34 | 0.009001 | TRUE | TRUE |
| PTPRB | -0.733121329 | 1.07539E-17 | -0.0459205344180061 | 0.90385463577394 | -1 | TRUE | FALSE | 1 | Hahn_only | 0.167 | 0.4985 | FALSE | FALSE |
| MX1 | 1.155622331 | 4.09401E-12 | 0.107245527720339 | 0.90385463577394 | 1 | TRUE | FALSE | 1 | Hahn_only | 1.088 | 0.00004233 | TRUE | TRUE |
| STX3 | -0.272413485 | 0.001031739 | -0.0365093703714202 | 0.902831631192354 | -1 | TRUE | FALSE | 1 | Hahn_only | -0.12 | 0.287 | TRUE | FALSE |
| PTN | 0.787847665 | 0.00000912087 | 0.0648446377066949 | 0.904012287086999 | 1 | TRUE | FALSE | 1 | Hahn_only | 0.906 | 0.0006531 | TRUE | TRUE |
| MTDH | -0.455324218 | 2.71001E-29 | -0.0232929582226051 | 0.90403553443115 | -1 | TRUE | FALSE | 1 | Hahn_only | -0.084 | 0.06989 | TRUE | FALSE |
| QPRT | 1.199670662 | 1.08011E-27 | 0.0566170902374504 | 0.90403553443115 | 1 | TRUE | FALSE | 1 | Hahn_only | 0.915 | 0.000002264 | TRUE | TRUE |
| URI1 | -0.205855928 | 8.63107E-10 | -0.024731858294679 | 0.90403553443115 | -1 | TRUE | FALSE | 1 | Hahn_only | -0.006 | 0.9141 | TRUE | FALSE |
| METRN | 0.368467415 | 0.000000831606 | 0.0544685778511644 | 0.90403553443115 | 1 | TRUE | FALSE | 1 | Hahn_only | 0.067 | 0.6142 | TRUE | FALSE |
| MOB3A | -0.146403179 | 0.04329844 | -0.0636194315372958 | 0.86081493935394 | -1 | TRUE | FALSE | 1 | Hahn_only | -0.263 | 0.0000392 | TRUE | TRUE |
| RPS26 | 0.238988646 | 0.037477608 | 0.0604211754165697 | 0.866848063285225 | 1 | TRUE | FALSE | 1 | Hahn_only | | | | FALSE |
| ZNF611 | -0.224364854 | 0.000351013 | -0.0357931685080565 | 0.904128431499487 | -1 | TRUE | FALSE | 1 | Hahn_only | -0.037 | 0.5194 | TRUE | FALSE |
| ADAP1 | 0.300558688 | 0.040174047 | 0.238171517127213 | 0.864476137725004 | 1 | TRUE | FALSE | 1 | Hahn_only | | | | FALSE |
| TUBB4A | -0.764024252 | 0.02924599 | -0.407542698048372 | 0.875477256093081 | -1 | TRUE | FALSE | 1 | Hahn_only | | | | FALSE |
| TGFBI | 0.408862719 | 0.001100642 | 0.0926990571767388 | 0.904128431499487 | 1 | TRUE | FALSE | 1 | Hahn_only | -0.027 | 0.9299 | FALSE | FALSE |
| F8 | -1.298387091 | 2.70094E-39 | -0.0656639740124046 | 0.905710128746046 | -1 | TRUE | FALSE | 1 | Hahn_only | -0.731 | 0.001419 | TRUE | TRUE |
| TMEM79 | 1.102885155 | 3.69055E-33 | 0.16371247988021 | 0.905710128746046 | 1 | TRUE | FALSE | 1 | Hahn_only | 0.347 | 0.0004533 | TRUE | TRUE |
| GNAI3 | -0.273294728 | 0.0000000103257 | -0.0278047881366852 | 0.905710128746046 | -1 | TRUE | FALSE | 1 | Hahn_only | -0.006 | 0.927 | TRUE | FALSE |
| HDAC11 | 0.287563101 | 0.00000107715 | 0.042915497696182 | 0.905710128746046 | 1 | TRUE | FALSE | 1 | Hahn_only | 0.326 | 0.006022 | TRUE | TRUE |
| EPM2A | -0.227513617 | 0.0000211234 | -0.0301775214358377 | 0.905710128746046 | -1 | TRUE | FALSE | 1 | Hahn_only | -0.509 | 0.000005765 | TRUE | TRUE |
| PHF23 | -0.196128796 | 0.000344945 | -0.0555076002261664 | 0.905456700884171 | -1 | TRUE | FALSE | 1 | Hahn_only | -0.688 | 0.0001977 | TRUE | TRUE |
| IL27RA | -0.276861567 | 0.0055165 | -0.0711462925576967 | 0.90030671074812 | -1 | TRUE | FALSE | 1 | Hahn_only | 0.218 | 0.1694 | FALSE | FALSE |
| CCDC28A | 0.467943944 | 0.0000000173879 | 0.0538985947739934 | 0.905849241910575 | 1 | TRUE | FALSE | 1 | Hahn_only | 0.044 | 0.7667 | TRUE | FALSE |

| gene | hahn_logFC | hahn_padj | meyer_logFC | meyer_FDR | direction | sig_hahn | sig_meyer | n_sig_bulk | sig_source | sc_logFC_pseudobulk | sc_adjP_pseudobulk | sc_same_direction | sc_sig_adjP_lt0.05 |
|---|---|---|---|---|---|---|---|---|---|---|---|---|---|
| EPS15 | -0.239563312 | 0.000000337097 | -0.0234837086701199 | 0.905849241910575 | -1 | TRUE | FALSE | 1 | Hahn_only | -0.072 | 0.1186 | TRUE | FALSE |
| TWNK | -0.282876976 | 0.000000647183 | -0.0748807021614317 | 0.905849241910575 | -1 | TRUE | FALSE | 1 | Hahn_only | -0.57 | 0.0002741 | TRUE | TRUE |
| B3GALNT1 | 0.184980533 | 0.034011847 | 0.0499071249602958 | 0.871866473644756 | 1 | TRUE | FALSE | 1 | Hahn_only | 0.23 | 0.2059 | TRUE | FALSE |
| BSN | 0.344444295 | 0.006718164 | 0.0898680922845388 | 0.899283788545642 | 1 | TRUE | FALSE | 1 | Hahn_only | 0.273 | 0.0571 | TRUE | FALSE |
| FMNL3 | 0.31706337 | 0.0004448 | 0.0545646038723222 | 0.905710128746046 | 1 | TRUE | FALSE | 1 | Hahn_only | 0.353 | 0.04093 | TRUE | TRUE |
| NTN1 | -0.469428697 | 0.013061521 | -0.115684207884455 | 0.893104067025773 | -1 | TRUE | FALSE | 1 | Hahn_only | 0.935 | 0.0004756 | FALSE | TRUE |
| PTGER3 | -1.177151627 | 0.0000639218 | -0.24759445007726 | 0.906114901482489 | -1 | TRUE | FALSE | 1 | Hahn_only | -1.096 | 0.01233 | TRUE | TRUE |
| SIGLEC1 | -0.956551231 | 0.00000259188 | -0.109310312219305 | 0.906332565057256 | -1 | TRUE | FALSE | 1 | Hahn_only | -0.456 | 0.09662 | TRUE | FALSE |
| KCNJ3 | 1.66077781 | 0.000114449 | 0.278033627784826 | 0.906241290103624 | 1 | TRUE | FALSE | 1 | Hahn_only | 2.659 | 0.000007103 | TRUE | TRUE |
| MED13L | -0.60394573 | 8.76638E-26 | -0.0222208956152407 | 0.906590547205839 | -1 | TRUE | FALSE | 1 | Hahn_only | -0.147 | 0.006268 | TRUE | TRUE |
| ZFP82 | 0.451063534 | 5.09881E-13 | 0.0640190742029772 | 0.906845039498278 | 1 | TRUE | FALSE | 1 | Hahn_only | 0.296 | 0.00006397 | TRUE | TRUE |
| SETD4 | 0.181980069 | 0.002331331 | 0.0362820869245984 | 0.904733962517448 | 1 | TRUE | FALSE | 1 | Hahn_only | -0.032 | 0.6626 | FALSE | FALSE |
| AC009318.2 | -0.242778546 | 0.014727909 | -0.155971856129089 | 0.892432244922973 | -1 | TRUE | FALSE | 1 | Hahn_only | | | | FALSE |
| HRCT1 | -1.656316351 | 1.38155E-16 | -0.241143916396067 | 0.907459739397319 | -1 | TRUE | FALSE | 1 | Hahn_only | -1.353 | 0.0004343 | TRUE | TRUE |
| ANKRD40 | -0.306020504 | 0.00000000287451 | -0.0294665277597721 | 0.907459739397319 | -1 | TRUE | FALSE | 1 | Hahn_only | -0.031 | 0.7341 | TRUE | FALSE |
| RRP1B | -0.276099317 | 5.78766E-11 | -0.0354788750966202 | 0.907475657865695 | -1 | TRUE | FALSE | 1 | Hahn_only | 0.03 | 0.6956 | FALSE | FALSE |
| OSCP1 | 0.270780334 | 0.000123087 | 0.0688461812617367 | 0.907459739397319 | 1 | TRUE | FALSE | 1 | Hahn_only | 0.448 | 0.002204 | TRUE | TRUE |
| RFESD | 0.195687571 | 0.020154639 | 0.13154541815623 | 0.88749168995415 | 1 | TRUE | FALSE | 1 | Hahn_only | 0.144 | 0.3666 | TRUE | FALSE |
| TBC1D15 | -0.231562415 | 0.00000144547 | -0.0297920180840627 | 0.907716956971415 | -1 | TRUE | FALSE | 1 | Hahn_only | -0.061 | 0.2764 | TRUE | FALSE |
| CMKLR1 | -0.528929085 | 0.00042234 | -0.0871449052395566 | 0.907459739397319 | -1 | TRUE | FALSE | 1 | Hahn_only | -0.354 | 0.07654 | TRUE | FALSE |
| DDX23 | -0.114721231 | 0.001171849 | -0.0260913110051704 | 0.906731757216856 | -1 | TRUE | FALSE | 1 | Hahn_only | 0.022 | 0.8361 | FALSE | FALSE |
| NAP1L2 | 0.643683983 | 0.0000000740731 | 0.0635755375555449 | 0.907932940630856 | 1 | TRUE | FALSE | 1 | Hahn_only | | | | FALSE |
| TUBG2 | 0.33672551 | 0.0000505651 | 0.0324637224480244 | 0.908089958520441 | 1 | TRUE | FALSE | 1 | Hahn_only | 0.065 | 0.4942 | TRUE | FALSE |
| RBX1 | 0.203215807 | 0.00023865 | 0.0355960476973237 | 0.907932940630856 | 1 | TRUE | FALSE | 1 | Hahn_only | -0.286 | 0.000001238 | FALSE | TRUE |
| MEX3C | -0.123589608 | 0.009607124 | -0.0364337001643662 | 0.89863493115312 | -1 | TRUE | FALSE | 1 | Hahn_only | 0.223 | 0.01517 | FALSE | TRUE |
| VPS26B | -0.179972861 | 0.000000889648 | -0.0250744613272022 | 0.908268670431263 | -1 | TRUE | FALSE | 1 | Hahn_only | 0.289 | 0.0000353 | FALSE | TRUE |
| ALKBH1 | -0.154971649 | 0.002445682 | -0.0600227670221194 | 0.905849241910575 | -1 | TRUE | FALSE | 1 | Hahn_only | -0.129 | 0.01374 | TRUE | TRUE |
| BCKDHB | -0.264912535 | 0.000868236 | -0.0505687637497168 | 0.907459739397319 | -1 | TRUE | FALSE | 1 | Hahn_only | -0.366 | 0.004426 | TRUE | TRUE |
| KLHDC9 | 1.38678241 | 3.62628E-36 | 0.11547718797775 | 0.908332273848904 | 1 | TRUE | FALSE | 1 | Hahn_only | | | | FALSE |
| AC073857.1 | 0.341748938 | 0.001058395 | 0.226904908866265 | 0.907459739397319 | 1 | TRUE | FALSE | 1 | Hahn_only | | | | FALSE |
| ADHFE1 | 0.436643574 | 0.000001381 | 0.048573038842025 | 0.908806084089697 | 1 | TRUE | FALSE | 1 | Hahn_only | -0.394 | 0.01254 | FALSE | TRUE |
| WDFY2 | -0.176795824 | 0.045545189 | -0.0471366974427169 | 0.863290966877298 | -1 | TRUE | FALSE | 1 | Hahn_only | -0.369 | 0.00008463 | TRUE | TRUE |
| PTRH1 | 0.332726677 | 0.001371524 | 0.0964037939140785 | 0.90753114828813 | 1 | TRUE | FALSE | 1 | Hahn_only | -0.041 | 0.7066 | FALSE | FALSE |
| TAB2 | -0.463061545 | 1.99704E-19 | -0.0223795096405176 | 0.908993374073885 | -1 | TRUE | FALSE | 1 | Hahn_only | 0.064 | 0.2353 | FALSE | FALSE |
| TDRD10 | 0.655277533 | 0.000000342626 | 0.0709655249986277 | 0.908993374073885 | 1 | TRUE | FALSE | 1 | Hahn_only | 0.632 | 0.001522 | TRUE | TRUE |
| AQP3 | -1.254913738 | 0.00000046208 | -0.200436208357572 | 0.908993374073885 | -1 | TRUE | FALSE | 1 | Hahn_only | -0.638 | 0.05157 | TRUE | FALSE |
| FAM180A | -1.356085693 | 0.000000490741 | -0.166742913248996 | 0.908993374073885 | -1 | TRUE | FALSE | 1 | Hahn_only | -0.822 | 0.02708 | TRUE | TRUE |
| SGK1 | -2.331314753 | 1.15077E-59 | -0.131230767699994 | 0.909161990767595 | -1 | TRUE | FALSE | 1 | Hahn_only | -0.097 | 0.6846 | TRUE | FALSE |
| POLR3H | -0.44629871 | 3.43048E-13 | -0.0362456245456459 | 0.909175997678338 | -1 | TRUE | FALSE | 1 | Hahn_only | -0.457 | 0.00000679 | TRUE | TRUE |
| MFAP5 | -1.335960617 | 0.000000334856 | -0.145500421726808 | 0.909175997678338 | -1 | TRUE | FALSE | 1 | Hahn_only | -1.297 | 0.00005713 | TRUE | TRUE |
| DOHH | -0.328443043 | 0.0000418115 | -0.0853610600534598 | 0.909161990767595 | -1 | TRUE | FALSE | 1 | Hahn_only | -0.347 | 0.06658 | TRUE | FALSE |
| APBB1 | -0.431738015 | 1.89269E-16 | -0.0229154973670232 | 0.909258266326602 | -1 | TRUE | FALSE | 1 | Hahn_only | -0.078 | 0.3695 | TRUE | FALSE |
| C9orf64 | 0.219429072 | 0.0000121838 | 0.0450694693551052 | 0.909258266326602 | 1 | TRUE | FALSE | 1 | Hahn_only | 0.103 | 0.3914 | TRUE | FALSE |
| RHOQP3 | -0.447190757 | 0.00000178225 | -0.218802956241004 | 0.909269254685335 | -1 | TRUE | FALSE | 1 | Hahn_only | | | | FALSE |
| ETFB | 0.292113777 | 0.000037092 | 0.0449933758840663 | 0.909258266326602 | 1 | TRUE | FALSE | 1 | Hahn_only | -0.314 | 0.02474 | FALSE | TRUE |
| AC245060.4 | -0.294353275 | 0.0000490052 | -0.0502309173610356 | 0.909258266326602 | -1 | TRUE | FALSE | 1 | Hahn_only | | | | FALSE |
| TOR2A | 0.326871306 | 0.000128361 | 0.0719644303786582 | 0.909258266326602 | 1 | TRUE | FALSE | 1 | Hahn_only | -0.397 | 0.06564 | FALSE | FALSE |
| PAXIP1-AS2 | 0.38584788 | 0.000150908 | 0.0721539342587543 | 0.909258266326602 | 1 | TRUE | FALSE | 1 | Hahn_only | 0.661 | 0.000001606 | TRUE | TRUE |
| ITCH | -0.471255042 | 9.79566E-29 | -0.0201372344049675 | 0.909430243450852 | -1 | TRUE | FALSE | 1 | Hahn_only | -0.216 | 0.0000002725 | TRUE | TRUE |
| RPN1 | -0.508983896 | 4.37422E-27 | -0.0254021280798552 | 0.909430243450852 | -1 | TRUE | FALSE | 1 | Hahn_only | -0.054 | 0.6584 | TRUE | FALSE |
| TGIF1 | -0.425219629 | 0.000000490213 | -0.0732646491933222 | 0.909430243450852 | -1 | TRUE | FALSE | 1 | Hahn_only | -0.125 | 0.3744 | TRUE | FALSE |
| SLC22A4 | 0.705340116 | 0.00000268403 | 0.163259209930843 | 0.909440523219436 | 1 | TRUE | FALSE | 1 | Hahn_only | -0.539 | 0.001859 | FALSE | TRUE |
| ZNF550 | 0.219789129 | 0.001652689 | 0.0452655710391054 | 0.908089958520441 | 1 | TRUE | FALSE | 1 | Hahn_only | 0.082 | 0.3275 | TRUE | FALSE |
| STOML1 | 0.205841364 | 0.013957657 | 0.0654136111689641 | 0.895907186719519 | 1 | TRUE | FALSE | 1 | Hahn_only | -0.034 | 0.84 | FALSE | FALSE |
| ZXDA | 0.233228499 | 0.001143106 | 0.0612316931887197 | 0.909018772517262 | 1 | TRUE | FALSE | 1 | Hahn_only | | | | FALSE |
| SMG9 | 0.345997796 | 0.00000326868 | 0.0385905179970137 | 0.910165852512406 | 1 | TRUE | FALSE | 1 | Hahn_only | -0.006 | 0.9563 | FALSE | FALSE |

| gene | hahn_logFC | hahn_padj | meyer_logFC | meyer_FDR | direction | sig_hahn | sig_meyer | n_sig_bulk | sig_source | sc_logFC_pseudobulk | sc_adjP_pseudobulk | sc_same_direction | sc_sig_adjP_lt0.05 |
|---|---|---|---|---|---|---|---|---|---|---|---|---|---|
| HMBS | -0.26089477 | 0.000327004 | -0.058021663318373 | 0.909882686064735 | -1 | TRUE | FALSE | 1 | Hahn_only | -0.072 | 0.6312 | TRUE | FALSE |
| CD14 | -1.032602452 | 0.000000017887 | -0.0735818278006563 | 0.910239301416287 | -1 | TRUE | FALSE | 1 | Hahn_only | -0.859 | 0.001975 | TRUE | TRUE |
| INHBA | 0.903434813 | 0.001550567 | 0.118701709844156 | 0.908993374073885 | 1 | TRUE | FALSE | 1 | Hahn_only | 1.948 | 0.0002189 | TRUE | TRUE |
| OTUD4 | -0.485218528 | 2.2122E-12 | -0.0238780111302866 | 0.910579428243444 | -1 | TRUE | FALSE | 1 | Hahn_only | -0.154 | 0.001706 | TRUE | TRUE |
| EPDR1 | 0.702605495 | 3.24645E-13 | 0.0549841198076713 | 0.910583015985298 | 1 | TRUE | FALSE | 1 | Hahn_only | 0.397 | 0.01512 | TRUE | TRUE |
| TAF4B | -0.508461219 | 0.0000013296 | -0.0693683754432283 | 0.910588841971012 | -1 | TRUE | FALSE | 1 | Hahn_only | -0.296 | 0.004569 | TRUE | TRUE |
| ARHGAP15 | 0.51078211 | 0.000457461 | 0.0894196002013138 | 0.910583015985298 | 1 | TRUE | FALSE | 1 | Hahn_only | 0.338 | 0.06635 | TRUE | FALSE |
| FSCN1 | 1.322491383 | 2.12146E-27 | 0.0896796873924608 | 0.911044150822702 | 1 | TRUE | FALSE | 1 | Hahn_only | 1.209 | 0.00003175 | TRUE | TRUE |
| AL118506.1 | 0.576075752 | 1.07051E-11 | 0.0485486496144861 | 0.911161349491376 | 1 | TRUE | FALSE | 1 | Hahn_only | | | | FALSE |
| MSI1 | 0.23084397 | 0.040289824 | 0.129070478909713 | 0.87151376173526 | 1 | TRUE | FALSE | 1 | Hahn_only | -0.073 | 0.6773 | FALSE | FALSE |
| ZNRD1 | 0.305778846 | 0.0000181087 | 0.0601236182121239 | 0.911795512582963 | 1 | TRUE | FALSE | 1 | Hahn_only | 0.081 | 0.6134 | TRUE | FALSE |
| AP002360.2 | 0.815319913 | 1.76573E-15 | 0.0615632616334186 | 0.911900394883235 | 1 | TRUE | FALSE | 1 | Hahn_only | | | | FALSE |
| CASP1 | 0.971839948 | 4.47727E-15 | 0.0684926827597197 | 0.911900394883235 | 1 | TRUE | FALSE | 1 | Hahn_only | 0.918 | 0.00002836 | TRUE | TRUE |
| RAD9A | 0.412356218 | 0.00000369188 | 0.0952815594782147 | 0.912020318710229 | 1 | TRUE | FALSE | 1 | Hahn_only | 0.157 | 0.03433 | TRUE | TRUE |
| TLK2 | -0.392780882 | 1.49025E-24 | -0.0233861286572402 | 0.912221648283855 | -1 | TRUE | FALSE | 1 | Hahn_only | -0.192 | 0.000001586 | TRUE | TRUE |
| F2RL3 | -3.760858289 | 8.21782E-25 | -0.23711938328422 | 0.912301888534386 | -1 | TRUE | FALSE | 1 | Hahn_only | -1.607 | 0.00006971 | TRUE | TRUE |
| IL1RL1 | -6.613135033 | 1.25373E-73 | -0.177031797596678 | 0.912301888534386 | -1 | TRUE | FALSE | 1 | Hahn_only | | | | FALSE |
| PTP4A2 | -0.569944101 | 3.70888E-27 | -0.0248572220240952 | 0.912301888534386 | -1 | TRUE | FALSE | 1 | Hahn_only | -0.359 | 0.000129 | TRUE | TRUE |
| STX16 | 0.666781896 | 8.63982E-20 | 0.0313483419855105 | 0.912301888534386 | 1 | TRUE | FALSE | 1 | Hahn_only | 0.201 | 0.00005798 | TRUE | TRUE |
| UBE4A | -0.429009839 | 2.353E-22 | -0.025985610159669 | 0.912301888534386 | -1 | TRUE | FALSE | 1 | Hahn_only | -0.073 | 0.2416 | TRUE | FALSE |
| VWF | -0.841148463 | 1.08739E-29 | -0.0391757725809299 | 0.912301888534386 | -1 | TRUE | FALSE | 1 | Hahn_only | -0.386 | 0.04198 | TRUE | TRUE |
| PIK3C2B | 0.564829134 | 2.02339E-16 | 0.0345246235032408 | 0.912301888534386 | 1 | TRUE | FALSE | 1 | Hahn_only | 0.81 | 0.0000001468 | TRUE | TRUE |
| ZNF668 | -0.476610005 | 2.72431E-13 | -0.0788183566627817 | 0.912301888534386 | -1 | TRUE | FALSE | 1 | Hahn_only | -0.144 | 0.1735 | TRUE | FALSE |
| C1orf122 | 0.420084211 | 0.0000000391176 | 0.0490165767315079 | 0.912301888534386 | 1 | TRUE | FALSE | 1 | Hahn_only | -0.586 | 0.0106 | FALSE | TRUE |
| THAP12 | 0.132151159 | 0.004880192 | 0.0308957680192046 | 0.907459739397319 | 1 | TRUE | FALSE | 1 | Hahn_only | -0.087 | 0.2131 | FALSE | FALSE |
| RPUSD1 | -0.287980459 | 0.0000836118 | -0.0738415441756426 | 0.912301888534386 | -1 | TRUE | FALSE | 1 | Hahn_only | | | | FALSE |
| MPV17L | 0.277226257 | 0.00010585 | 0.060690587709754 | 0.912301888534386 | 1 | TRUE | FALSE | 1 | Hahn_only | 0.075 | 0.5083 | TRUE | FALSE |
| STK33 | 0.210741437 | 0.000136855 | 0.0283477483358684 | 0.912301888534386 | 1 | TRUE | FALSE | 1 | Hahn_only | 0.005 | 0.9857 | TRUE | FALSE |
| CHKA | 0.470796595 | 0.000343938 | 0.0347152057553918 | 0.912301888534386 | 1 | TRUE | FALSE | 1 | Hahn_only | -0.22 | 0.09076 | FALSE | FALSE |
| CCDC117 | -0.164258495 | 0.012168477 | -0.0441917779458206 | 0.90070763003176 | -1 | TRUE | FALSE | 1 | Hahn_only | -0.095 | 0.2873 | TRUE | FALSE |
| NUP54 | 0.114604626 | 0.009236427 | 0.0361879510793544 | 0.903776464049027 | 1 | TRUE | FALSE | 1 | Hahn_only | -0.036 | 0.4186 | FALSE | FALSE |
| ZNF528-AS1 | 0.826811177 | 8.36252E-16 | 0.0535819190678891 | 0.913156949957774 | 1 | TRUE | FALSE | 1 | Hahn_only | 0.359 | 0.0001566 | TRUE | TRUE |
| COA5 | 0.403581009 | 7.9262E-19 | 0.0318808066856693 | 0.91323791770405 | 1 | TRUE | FALSE | 1 | Hahn_only | -0.069 | 0.553 | FALSE | FALSE |
| SPNS2 | -0.87182738 | 4.87143E-18 | -0.0540544167022496 | 0.913298570874995 | -1 | TRUE | FALSE | 1 | Hahn_only | -0.473 | 0.01571 | TRUE | TRUE |
| OTUD1 | -0.686529321 | 0.009706374 | -0.0965846444685244 | 0.90385463577394 | -1 | TRUE | FALSE | 1 | Hahn_only | -0.119 | 0.878 | TRUE | FALSE |
| ZNF710-AS1 | 0.332147549 | 0.000620204 | 0.0562673630048343 | 0.913124267205089 | 1 | TRUE | FALSE | 1 | Hahn_only | 0.309 | 0.01827 | TRUE | TRUE |
| AC007920.2 | 1.084087179 | 5.49948E-16 | 0.137894206160086 | 0.914169568565361 | 1 | TRUE | FALSE | 1 | Hahn_only | 0.892 | 0.0003396 | TRUE | TRUE |
| XBP1 | -0.42722052 | 0.0000000076944 | -0.0342275271514349 | 0.914169568565361 | -1 | TRUE | FALSE | 1 | Hahn_only | -0.559 | 0.00004815 | TRUE | TRUE |
| TEAD2 | -0.358844181 | 0.000000131382 | -0.0355926947334301 | 0.914169568565361 | -1 | TRUE | FALSE | 1 | Hahn_only | -0.16 | 0.0603 | TRUE | FALSE |
| FXYD1 | 0.3449865 | 0.006870185 | 0.127264406704837 | 0.907475657865695 | 1 | TRUE | FALSE | 1 | Hahn_only | 0.35 | 0.1046 | TRUE | FALSE |
| COQ8B | 0.449746602 | 0.0000000010527 | 0.0482324283349501 | 0.914448833627108 | 1 | TRUE | FALSE | 1 | Hahn_only | 0.145 | 0.07423 | TRUE | FALSE |
| RBBP9 | 0.350799859 | 0.0000000112929 | 0.0441018078699886 | 0.914448833627108 | 1 | TRUE | FALSE | 1 | Hahn_only | 0.887 | 0.000178 | TRUE | TRUE |
| HAND2 | 0.446575735 | 0.0000000610577 | 0.0371901866524458 | 0.914448833627108 | 1 | TRUE | FALSE | 1 | Hahn_only | -0.056 | 0.7866 | FALSE | FALSE |
| HSD3B7 | 0.485298858 | 0.00000143102 | 0.0712859912254664 | 0.914448833627108 | 1 | TRUE | FALSE | 1 | Hahn_only | | | | FALSE |
| SP3 | -0.227052655 | 0.0000000811074 | -0.024400134201071 | 0.914601107494326 | -1 | TRUE | FALSE | 1 | Hahn_only | -0.043 | 0.5342 | TRUE | FALSE |
| MRPL2 | 0.137064092 | 0.011319648 | 0.0322709533447582 | 0.903293741129793 | 1 | TRUE | FALSE | 1 | Hahn_only | -0.237 | 0.0256 | FALSE | TRUE |
| SYNC | 0.367356893 | 0.007259247 | 0.079570119690804 | 0.907459739397319 | 1 | TRUE | FALSE | 1 | Hahn_only | 0.006 | 0.9394 | TRUE | FALSE |
| LINC00667 | -0.140050257 | 0.001625257 | -0.0325055388287021 | 0.913124267205089 | -1 | TRUE | FALSE | 1 | Hahn_only | -0.008 | 0.9468 | TRUE | FALSE |
| USP4 | 0.157275442 | 0.000458915 | 0.0208172429973545 | 0.914448833627108 | 1 | TRUE | FALSE | 1 | Hahn_only | -0.021 | 0.6412 | FALSE | FALSE |
| COG2 | -0.194013958 | 0.00000621647 | -0.0226012617692683 | 0.91496639830274 | -1 | TRUE | FALSE | 1 | Hahn_only | 0.06 | 0.2401 | FALSE | FALSE |
| FNDC1 | 3.541239128 | 9.15329E-75 | 0.106455357472356 | 0.915019871743706 | 1 | TRUE | FALSE | 1 | Hahn_only | 2.665 | 0.000000001019 | TRUE | TRUE |
| PPP6R2 | -0.209742302 | 0.0000000207066 | -0.0229166338638023 | 0.91506731909962 | -1 | TRUE | FALSE | 1 | Hahn_only | -0.227 | 0.00000395 | TRUE | TRUE |
| OCIAD2 | -0.245067163 | 0.007670061 | -0.0561224555269736 | 0.907459739397319 | -1 | TRUE | FALSE | 1 | Hahn_only | 0.271 | 0.04603 | FALSE | TRUE |
| ELAC1 | 0.164863578 | 0.049132537 | 0.100304224168531 | 0.866160990526063 | 1 | TRUE | FALSE | 1 | Hahn_only | 0.195 | 0.06452 | TRUE | FALSE |
| REEP1 | 0.233929546 | 0.000310251 | 0.0457935871542702 | 0.915035772795895 | 1 | TRUE | FALSE | 1 | Hahn_only | 0.501 | 0.003867 | TRUE | TRUE |
| DBNDD2 | -0.370050398 | 0.0000463399 | -0.0827119177716741 | 0.915312815626692 | -1 | TRUE | FALSE | 1 | Hahn_only | -0.18 | 0.6103 | TRUE | FALSE |

| gene | hahn_logFC | hahn_padj | meyer_logFC | meyer_FDR | direction | sig_hahn | sig_meyer | n_sig_bulk | sig_source | sc_logFC_pseudobulk | sc_adjP_pseudobulk | sc_same_direction | sc_sig_adjP_lt0.05 |
|---|---|---|---|---|---|---|---|---|---|---|---|---|---|
| MAZ | -0.169788883 | 0.013741488 | -0.046579188305279 | 0.901803689585646 | -1 | TRUE | FALSE | 1 | Hahn_only | -0.167 | 0.4237 | TRUE | FALSE |
| PDIA3 | -0.244307232 | 0.000037121 | -0.0282265753340367 | 0.91550944188915 | -1 | TRUE | FALSE | 1 | Hahn_only | 0.057 | 0.574 | FALSE | FALSE |
| TPP1 | -0.139188372 | 0.004982192 | -0.0336342416468808 | 0.910579428243444 | -1 | TRUE | FALSE | 1 | Hahn_only | -0.162 | 0.4095 | TRUE | FALSE |
| ESYT2 | -0.185479117 | 0.013211602 | -0.0279036047321747 | 0.902396977690982 | -1 | TRUE | FALSE | 1 | Hahn_only | -0.062 | 0.4383 | TRUE | FALSE |
| SCD | -0.965982556 | 0.003859337 | -0.123713433286913 | 0.911801954168557 | -1 | TRUE | FALSE | 1 | Hahn_only | -1.063 | 0.07945 | TRUE | FALSE |
| ALDH5A1 | 0.273493914 | 0.000161862 | 0.039927900028652 | 0.91550944188915 | 1 | TRUE | FALSE | 1 | Hahn_only | 0.564 | 0.00001883 | TRUE | TRUE |
| HACL1 | -0.21012323 | 0.00079376 | -0.0372664795459013 | 0.915019871743706 | -1 | TRUE | FALSE | 1 | Hahn_only | 0.031 | 0.6412 | FALSE | FALSE |
| NRDE2 | -0.170343039 | 0.00089979 | -0.0302073452638382 | 0.915019871743706 | -1 | TRUE | FALSE | 1 | Hahn_only | -0.111 | 0.01793 | TRUE | TRUE |
| SPATA5 | -0.194047843 | 0.002089841 | -0.0384186690799806 | 0.913834479385714 | -1 | TRUE | FALSE | 1 | Hahn_only | 0.036 | 0.5111 | FALSE | FALSE |
| FAM117A | 0.470547812 | 0.0000000881666 | 0.0461314297812984 | 0.916106583176304 | 1 | TRUE | FALSE | 1 | Hahn_only | 0.391 | 0.0000736 | TRUE | TRUE |
| SECISBP2L | -0.296618995 | 0.000000548814 | -0.0211939285861797 | 0.916113651728152 | -1 | TRUE | FALSE | 1 | Hahn_only | 0.072 | 0.1265 | FALSE | FALSE |
| AC005332.3 | -0.31190084 | 0.002055452 | -0.236022894977303 | 0.914169568565361 | -1 | TRUE | FALSE | 1 | Hahn_only | 0.091 | 0.6394 | FALSE | FALSE |
| SRRM4 | 0.780086454 | 0.00014406 | 0.1228962324289 | 0.916093311188774 | 1 | TRUE | FALSE | 1 | Hahn_only | 0.009 | 0.9743 | TRUE | FALSE |
| TP53I3 | 0.39723054 | 0.007281104 | 0.0719893654361611 | 0.908993374073885 | 1 | TRUE | FALSE | 1 | Hahn_only | 0.064 | 0.5747 | TRUE | FALSE |
| BAZ2A | -0.194952451 | 0.000984359 | -0.0229310827495822 | 0.91550944188915 | -1 | TRUE | FALSE | 1 | Hahn_only | -0.139 | 0.004556 | TRUE | TRUE |
| NT5E | 1.024269764 | 2.28633E-10 | 0.110142319931869 | 0.916503297267801 | 1 | TRUE | FALSE | 1 | Hahn_only | 1.184 | 0.00000005928 | TRUE | TRUE |
| PRKCE | -0.593096207 | 1.29779E-16 | -0.0340035253994773 | 0.916555811621105 | -1 | TRUE | FALSE | 1 | Hahn_only | 0.127 | 0.09426 | FALSE | FALSE |
| CFAP20 | 0.510344333 | 4.26081E-28 | 0.0371000534787542 | 0.916561419770719 | 1 | TRUE | FALSE | 1 | Hahn_only | 0.371 | 0.000699 | TRUE | TRUE |
| SLC35C1 | -0.395574892 | 0.0000000346838 | -0.0463131096093312 | 0.916561419770719 | -1 | TRUE | FALSE | 1 | Hahn_only | 0.242 | 0.2573 | FALSE | FALSE |
| AC011498.4 | -0.582017694 | 0.012702881 | -0.113441233918773 | 0.90403553443115 | -1 | TRUE | FALSE | 1 | Hahn_only | | | | FALSE |
| AC005332.6 | -0.488773487 | 1.11441E-24 | -0.0713072437167887 | 0.916987741339804 | -1 | TRUE | FALSE | 1 | Hahn_only | -0.067 | 0.6429 | TRUE | FALSE |
| RASSF8 | -0.391570005 | 0.00000000776322 | -0.0348484598954967 | 0.917287839576738 | -1 | TRUE | FALSE | 1 | Hahn_only | -0.164 | 0.1144 | TRUE | FALSE |
| SAMHD1 | -1.362661701 | 2.45192E-40 | -0.0536792977890913 | 0.917387686319649 | -1 | TRUE | FALSE | 1 | Hahn_only | -1.192 | 0.000000005285 | TRUE | TRUE |
| NUP50 | -0.131338343 | 0.011425242 | -0.0331558537656828 | 0.906241290103624 | -1 | TRUE | FALSE | 1 | Hahn_only | -0.228 | 0.002348 | TRUE | TRUE |
| DHCR24 | -0.571041841 | 0.011661117 | -0.137092130403174 | 0.906091560688724 | -1 | TRUE | FALSE | 1 | Hahn_only | -1.094 | 0.0001771 | TRUE | TRUE |
| ZRSR2 | 0.166383109 | 0.015865084 | 0.0467749810974077 | 0.901890267762868 | 1 | TRUE | FALSE | 1 | Hahn_only | 0.126 | 0.02933 | TRUE | TRUE |
| ZNF419 | 0.315100533 | 0.001067877 | 0.0437806462772456 | 0.916866100940345 | 1 | TRUE | FALSE | 1 | Hahn_only | 0.098 | 0.399 | TRUE | FALSE |
| ZNF217 | -0.218867942 | 0.004707627 | -0.0439389793851213 | 0.91323791770405 | -1 | TRUE | FALSE | 1 | Hahn_only | 0.196 | 0.08841 | FALSE | FALSE |
| MEN1 | 0.172984116 | 0.000193419 | 0.0471739349460255 | 0.917787664674349 | 1 | TRUE | FALSE | 1 | Hahn_only | 0.025 | 0.8805 | TRUE | FALSE |
| EIF5A | -0.325512024 | 0.00000000198511 | -0.0269661725500697 | 0.917988315001538 | -1 | TRUE | FALSE | 1 | Hahn_only | | | | FALSE |
| UBE2D1 | 0.253564787 | 0.005697221 | 0.0289289216313893 | 0.912301888534386 | 1 | TRUE | FALSE | 1 | Hahn_only | 0.071 | 0.7127 | TRUE | FALSE |
| ITPRIPL2 | -0.352629619 | 0.0000216446 | -0.037927500376633 | 0.917988315001538 | -1 | TRUE | FALSE | 1 | Hahn_only | 0.085 | 0.5744 | FALSE | FALSE |
| AK9 | -0.458992281 | 0.00000000182673 | -0.0390085352704739 | 0.918077969798177 | -1 | TRUE | FALSE | 1 | Hahn_only | -0.039 | 0.7071 | TRUE | FALSE |
| LRMP | 0.964275428 | 0.00000519647 | 0.0973706605940347 | 0.918077969798177 | 1 | TRUE | FALSE | 1 | Hahn_only | 1.162 | 0.000006312 | TRUE | TRUE |
| PIN1 | 0.138053875 | 0.008826246 | 0.0350690061421535 | 0.909430243450852 | 1 | TRUE | FALSE | 1 | Hahn_only | -0.097 | 0.1563 | FALSE | FALSE |
| CUTC | -0.254186929 | 0.0000103136 | -0.0355423566769198 | 0.918258802016833 | -1 | TRUE | FALSE | 1 | Hahn_only | -0.103 | 0.05786 | TRUE | FALSE |
| AL662844.4 | 0.63217211 | 0.00000000724745 | 0.0965701976354843 | 0.918301234999773 | 1 | TRUE | FALSE | 1 | Hahn_only | 0.119 | 0.6881 | TRUE | FALSE |
| PDGFB | -0.357284615 | 0.000840258 | -0.049772512039275 | 0.917680388305757 | -1 | TRUE | FALSE | 1 | Hahn_only | 0.173 | 0.4178 | FALSE | FALSE |
| GLOD4 | 0.561577301 | 5.72554E-30 | 0.0389098750464979 | 0.91862777388856 | 1 | TRUE | FALSE | 1 | Hahn_only | 0.24 | 0.004731 | TRUE | TRUE |
| CCDC102B | 0.654920724 | 2.85023E-14 | 0.049680033569407 | 0.91862777388856 | 1 | TRUE | FALSE | 1 | Hahn_only | 1.22 | 0.000006525 | TRUE | TRUE |
| KDM2B | 0.326325373 | 3.05112E-10 | 0.0338149584100218 | 0.91862777388856 | 1 | TRUE | FALSE | 1 | Hahn_only | 0.539 | 1.396E-10 | TRUE | TRUE |
| TLN2 | -0.194034367 | 0.042363372 | -0.0517405800710644 | 0.876402756488168 | -1 | TRUE | FALSE | 1 | Hahn_only | 0.083 | 0.4648 | FALSE | FALSE |
| NFIA | -0.272679596 | 5.70521E-11 | -0.0190319465341454 | 0.918972454513546 | -1 | TRUE | FALSE | 1 | Hahn_only | 0.012 | 0.8859 | FALSE | FALSE |
| PMS2 | 0.162043246 | 0.008763843 | 0.0441106165052385 | 0.91033884377928 | 1 | TRUE | FALSE | 1 | Hahn_only | 0.151 | 0.01726 | TRUE | TRUE |
| FGFR3 | 0.352229451 | 0.009423613 | 0.0895799164262584 | 0.909846153549553 | 1 | TRUE | FALSE | 1 | Hahn_only | 0.832 | 0.03581 | TRUE | TRUE |
| PGLS | 0.257079157 | 0.000181913 | 0.0592834383978749 | 0.919270160945551 | 1 | TRUE | FALSE | 1 | Hahn_only | -0.097 | 0.1929 | FALSE | FALSE |
| DEDD | -0.261512271 | 4.26938E-10 | -0.0374084324172385 | 0.919502744543742 | -1 | TRUE | FALSE | 1 | Hahn_only | -0.323 | 0.000003152 | TRUE | TRUE |
| TANK | -0.409333629 | 6.23778E-26 | -0.031169645340297 | 0.919551244005058 | -1 | TRUE | FALSE | 1 | Hahn_only | -0.56 | 0.000001171 | TRUE | TRUE |
| PCSK6 | -0.481806432 | 0.0000937195 | -0.0462740159216386 | 0.919502744543742 | -1 | TRUE | FALSE | 1 | Hahn_only | -0.223 | 0.2602 | TRUE | FALSE |
| TNFRSF21 | -0.454632937 | 0.000266546 | -0.0625515744351826 | 0.919551244005058 | -1 | TRUE | FALSE | 1 | Hahn_only | -0.228 | 0.2753 | TRUE | FALSE |
| CASP8 | 0.456980015 | 0.004804637 | 0.0605509453079644 | 0.915019871743706 | 1 | TRUE | FALSE | 1 | Hahn_only | 0.203 | 0.08622 | TRUE | FALSE |
| HSD17B11 | -0.350785195 | 0.0000779683 | -0.0486439090752735 | 0.919782940186558 | -1 | TRUE | FALSE | 1 | Hahn_only | -0.148 | 0.2741 | TRUE | FALSE |
| COX5B | 0.28857119 | 0.00000276239 | 0.0378125404613176 | 0.919912207069555 | 1 | TRUE | FALSE | 1 | Hahn_only | -0.049 | 0.8668 | FALSE | FALSE |
| PPM1E | -3.004865465 | 4.43213E-20 | -0.20806147433496 | 0.920146614903879 | -1 | TRUE | FALSE | 1 | Hahn_only | -0.275 | 0.207 | TRUE | FALSE |
| USP32 | -0.528880561 | 5.50151E-17 | -0.0337062419577632 | 0.920146614903879 | -1 | TRUE | FALSE | 1 | Hahn_only | -0.322 | 0.00000503 | TRUE | TRUE |
| EEF1AKMT2 | 0.600650632 | 7.15908E-13 | 0.0666300895774822 | 0.920146614903879 | 1 | TRUE | FALSE | 1 | Hahn_only | 0.061 | 0.1571 | TRUE | FALSE |

| gene | hahn_logFC | hahn_padj | meyer_logFC | meyer_FDR | direction | sig_hahn | sig_meyer | n_sig_bulk | sig_source | sc_logFC_pseudobulk | sc_adjP_pseudobulk | sc_same_direction | sc_sig_adjP_lt0.05 |
|---|---|---|---|---|---|---|---|---|---|---|---|---|---|
| ANXA5 | -0.462532334 | 2.52767E-11 | -0.0500440058190126 | 0.920146614903879 | -1 | TRUE | FALSE | 1 | Hahn_only | -0.315 | 0.1607 | TRUE | FALSE |
| ZFAT | -0.33913026 | 0.0000000531157 | -0.0367207841686143 | 0.920146614903879 | -1 | TRUE | FALSE | 1 | Hahn_only | -0.18 | 0.02172 | TRUE | TRUE |
| CLUHP3 | 0.631522692 | 0.000000114645 | 0.0452300665518285 | 0.920146614903879 | 1 | TRUE | FALSE | 1 | Hahn_only | | | | FALSE |
| FGD3 | 0.897104508 | 0.00000443333 | 0.074653471058574 | 0.920146614903879 | 1 | TRUE | FALSE | 1 | Hahn_only | 0.339 | 0.05521 | TRUE | FALSE |
| MAEL | 0.541416416 | 0.0000583615 | 0.123627579657751 | 0.920146614903879 | 1 | TRUE | FALSE | 1 | Hahn_only | 0.856 | 0.001174 | TRUE | TRUE |
| GPIHBP1 | -0.580646585 | 0.000469453 | -0.0847903647110643 | 0.919736969558608 | -1 | TRUE | FALSE | 1 | Hahn_only | -0.43 | 0.07605 | TRUE | FALSE |
| PILRB | 0.783381711 | 0.007949827 | 0.096538822275503 | 0.912301888534386 | 1 | TRUE | FALSE | 1 | Hahn_only | -0.064 | 0.5192 | FALSE | FALSE |
| MASTL | -0.307441188 | 0.011121156 | -0.0904725188557859 | 0.909161990767595 | -1 | TRUE | FALSE | 1 | Hahn_only | -0.52 | 0.0001519 | TRUE | TRUE |
| SERPINB9 | -0.236544023 | 0.009010779 | -0.0549591638174298 | 0.911304136476767 | -1 | TRUE | FALSE | 1 | Hahn_only | 0.482 | 0.04105 | FALSE | TRUE |
| RFC1 | -0.174918852 | 0.000193327 | -0.0250202616251694 | 0.920146614903879 | -1 | TRUE | FALSE | 1 | Hahn_only | 0.098 | 0.03607 | FALSE | TRUE |
| MEA1 | 0.179725293 | 0.001285477 | 0.0414978395259025 | 0.919088377017393 | 1 | TRUE | FALSE | 1 | Hahn_only | -0.251 | 0.1461 | FALSE | FALSE |
| NDUFC2 | 0.304561465 | 0.00000111451 | 0.0803549368184526 | 0.920637738685849 | 1 | TRUE | FALSE | 1 | Hahn_only | -0.369 | 0.1088 | FALSE | FALSE |
| ASH1L | -0.396906685 | 0.0000000109287 | -0.0162850839747258 | 0.920810905083757 | -1 | TRUE | FALSE | 1 | Hahn_only | -0.191 | 0.000005176 | TRUE | TRUE |
| VPS13A | -0.471287121 | 0.000000537178 | -0.0310361727334466 | 0.920810905083757 | -1 | TRUE | FALSE | 1 | Hahn_only | -0.159 | 0.04919 | TRUE | TRUE |
| MCMDC2 | 0.488402506 | 0.0000078585 | 0.0971478896540254 | 0.920810905083757 | 1 | TRUE | FALSE | 1 | Hahn_only | 0.887 | 0.00000008129 | TRUE | TRUE |
| G6PD | -1.019813786 | 3.47132E-20 | -0.0590120809428275 | 0.921084287432059 | -1 | TRUE | FALSE | 1 | Hahn_only | -0.955 | 0.00009333 | TRUE | TRUE |
| PIK3CB | -0.625180198 | 4.96106E-38 | -0.0235759593577073 | 0.921084287432059 | -1 | TRUE | FALSE | 1 | Hahn_only | 0.063 | 0.1888 | FALSE | FALSE |
| DHRS11 | 0.69259613 | 4.95149E-17 | 0.0642282844937291 | 0.921314714973492 | 1 | TRUE | FALSE | 1 | Hahn_only | 0.191 | 0.2881 | TRUE | FALSE |
| MAMLD1 | 0.608034113 | 0.000000195943 | 0.0626745494428235 | 0.921314714973492 | 1 | TRUE | FALSE | 1 | Hahn_only | 0.645 | 0.001357 | TRUE | TRUE |
| BVES-AS1 | -0.422150518 | 0.0000570261 | -0.0958392343631285 | 0.921325530313123 | -1 | TRUE | FALSE | 1 | Hahn_only | -0.043 | 0.8533 | TRUE | FALSE |
| CNPY3 | -0.199044286 | 0.000324231 | -0.03702147444334 | 0.921084287432059 | -1 | TRUE | FALSE | 1 | Hahn_only | 0.257 | 0.1255 | FALSE | FALSE |
| MRM2 | 0.162551232 | 0.000327178 | 0.0362467171377139 | 0.921084287432059 | 1 | TRUE | FALSE | 1 | Hahn_only | 0.108 | 0.3198 | TRUE | FALSE |
| PBXIP1 | 0.186971087 | 0.001536073 | 0.0318526909128003 | 0.919912207069555 | 1 | TRUE | FALSE | 1 | Hahn_only | 0.506 | 0.003463 | TRUE | TRUE |
| CDK11B | -0.177655655 | 0.000830098 | -0.0275523554052087 | 0.920810905083757 | -1 | TRUE | FALSE | 1 | Hahn_only | -0.328 | 0.00001795 | TRUE | TRUE |
| ELL | -0.275143731 | 0.000000797758 | -0.0364280424419764 | 0.921716867770253 | -1 | TRUE | FALSE | 1 | Hahn_only | -0.499 | 0.000000157 | TRUE | TRUE |
| LYSMD2 | 0.321652651 | 0.0010386 | 0.0888977736766945 | 0.920810905083757 | 1 | TRUE | FALSE | 1 | Hahn_only | 0.498 | 0.01462 | TRUE | TRUE |
| IDI2-AS1 | 0.460264124 | 0.001085599 | 0.0601281231932376 | 0.920810905083757 | 1 | TRUE | FALSE | 1 | Hahn_only | 0.277 | 0.3337 | TRUE | FALSE |
| NOL6 | -0.17945875 | 0.0000962374 | -0.0346556992969048 | 0.921899878387392 | -1 | TRUE | FALSE | 1 | Hahn_only | -0.221 | 0.04026 | TRUE | TRUE |
| CRISPLD2 | -1.976830463 | 1.30696E-46 | -0.0616099830666725 | 0.922107286851287 | -1 | TRUE | FALSE | 1 | Hahn_only | -1.671 | 4.873E-10 | TRUE | TRUE |
| ESYT1 | -0.2438114 | 0.00000470798 | -0.0313179651888169 | 0.922107286851287 | -1 | TRUE | FALSE | 1 | Hahn_only | -0.05 | 0.6741 | TRUE | FALSE |
| AL133367.1 | 1.004993801 | 7.58965E-10 | 0.100476540328024 | 0.922392879650059 | 1 | TRUE | FALSE | 1 | Hahn_only | 0.557 | 0.04099 | TRUE | TRUE |
| LARGE1 | -0.554952856 | 3.79825E-12 | -0.0282952830553348 | 0.922564711905752 | -1 | TRUE | FALSE | 1 | Hahn_only | -0.669 | 0.000004271 | TRUE | TRUE |
| HARS2 | 0.170462846 | 0.001122342 | 0.0274476699822533 | 0.921488779096073 | 1 | TRUE | FALSE | 1 | Hahn_only | -0.064 | 0.3976 | FALSE | FALSE |
| ZKSCAN7 | 0.448433931 | 0.000000653737 | 0.0711229166422957 | 0.922619772987434 | 1 | TRUE | FALSE | 1 | Hahn_only | -0.127 | 0.2799 | FALSE | FALSE |
| AKAP1 | -0.308507574 | 0.0000099131 | -0.0319698997780078 | 0.922619772987434 | -1 | TRUE | FALSE | 1 | Hahn_only | -0.185 | 0.3298 | TRUE | FALSE |
| REXO5 | 0.350307105 | 0.0000143094 | 0.0672276222890051 | 0.922619772987434 | 1 | TRUE | FALSE | 1 | Hahn_only | -1.098 | 0.00005635 | FALSE | TRUE |
| RBL2 | -0.345528647 | 1.8181E-15 | -0.0212738032254231 | 0.922637822307546 | -1 | TRUE | FALSE | 1 | Hahn_only | -0.231 | 0.0001761 | TRUE | TRUE |
| PSMD9 | 0.286199471 | 0.002030989 | 0.0711634483790115 | 0.920810905083757 | 1 | TRUE | FALSE | 1 | Hahn_only | -0.082 | 0.1006 | FALSE | FALSE |
| HLA-DMB | 0.755571148 | 0.00000230541 | 0.0683484026530249 | 0.922849617420902 | 1 | TRUE | FALSE | 1 | Hahn_only | 0.741 | 0.003252 | TRUE | TRUE |
| NCAPD3 | -0.309419707 | 0.00000186276 | -0.0354733947654957 | 0.923059085626245 | -1 | TRUE | FALSE | 1 | Hahn_only | -0.119 | 0.1352 | TRUE | FALSE |
| UNC119B | -0.247658585 | 0.000000647131 | -0.036275732622935 | 0.92312276613044 | -1 | TRUE | FALSE | 1 | Hahn_only | 0.024 | 0.8906 | FALSE | FALSE |
| CSGALNACT2 | -0.491438161 | 2.29888E-12 | -0.0381204524861162 | 0.923137840020415 | -1 | TRUE | FALSE | 1 | Hahn_only | -0.188 | 0.1286 | TRUE | FALSE |
| CD164 | -0.309606842 | 0.000000190251 | -0.0205200723226081 | 0.923137840020415 | -1 | TRUE | FALSE | 1 | Hahn_only | -0.791 | 0.00001979 | TRUE | TRUE |
| SLITRK6 | 1.992845052 | 0.00000000103962 | 0.222022273763078 | 0.923247961957802 | 1 | TRUE | FALSE | 1 | Hahn_only | | | | FALSE |
| PLCB2 | 1.1067976 | 6.37611E-12 | 0.0692200248926179 | 0.92329088611806 | 1 | TRUE | FALSE | 1 | Hahn_only | 0.449 | 0.04151 | TRUE | TRUE |
| PTCD2 | 0.512922119 | 6.43953E-16 | 0.0371467073941476 | 0.923345578892423 | 1 | TRUE | FALSE | 1 | Hahn_only | 0.405 | 0.00001381 | TRUE | TRUE |
| CLCC1 | -0.161305612 | 0.000000348497 | -0.0207799594107187 | 0.923346180962761 | -1 | TRUE | FALSE | 1 | Hahn_only | | | | FALSE |
| CDK2AP2 | -0.398786544 | 0.0000574066 | -0.0487325656931194 | 0.923345578892423 | -1 | TRUE | FALSE | 1 | Hahn_only | | | | FALSE |
| HPS1 | -0.27126162 | 0.0000421592 | -0.0432402513844099 | 0.92351796603097 | -1 | TRUE | FALSE | 1 | Hahn_only | -0.257 | 0.0008622 | TRUE | TRUE |
| NEU1 | -0.206827269 | 0.000622361 | -0.0441205929701942 | 0.923174859545835 | -1 | TRUE | FALSE | 1 | Hahn_only | -0.127 | 0.6796 | TRUE | FALSE |
| CRYZ | 0.224796828 | 0.021104307 | 0.0520248813507517 | 0.902727408133253 | 1 | TRUE | FALSE | 1 | Hahn_only | 0.73 | 0.000008176 | TRUE | TRUE |
| SGCA | 0.38996176 | 2.35205E-10 | 0.031651113106725 | 0.923869549496019 | 1 | TRUE | FALSE | 1 | Hahn_only | 0.172 | 0.3551 | TRUE | FALSE |
| NECAB1 | 1.004355814 | 0.0000000524515 | 0.100335122429279 | 0.923869549496019 | 1 | TRUE | FALSE | 1 | Hahn_only | -0.357 | 0.03936 | FALSE | TRUE |
| BAK1 | 0.169937029 | 0.006967214 | 0.0421913006273737 | 0.916912786565205 | 1 | TRUE | FALSE | 1 | Hahn_only | 0.06 | 0.754 | TRUE | FALSE |
| CYBB | -0.460032355 | 0.028967291 | -0.0959606369049176 | 0.894996586348896 | -1 | TRUE | FALSE | 1 | Hahn_only | -0.13 | 0.6311 | TRUE | FALSE |
| INTS12 | -0.366689902 | 5.05413E-19 | -0.0422839667209188 | 0.924016313922688 | -1 | TRUE | FALSE | 1 | Hahn_only | -0.115 | 0.03746 | TRUE | TRUE |

| gene | hahn_logFC | hahn_padj | meyer_logFC | meyer_FDR | direction | sig_hahn | sig_meyer | n_sig_bulk | sig_source | sc_logFC_pseudobulk | sc_adjP_pseudobulk | sc_same_direction | sc_sig_adjP_lt0.05 |
|---|---|---|---|---|---|---|---|---|---|---|---|---|---|
| SMAD4 | -0.335401943 | 2.08384E-12 | -0.0171149762112346 | 0.92436733923797 | -1 | TRUE | FALSE | 1 | Hahn_only | -0.248 | 0.000001925 | TRUE | TRUE |
| C12orf66 | -0.270534518 | 0.000331985 | -0.0447896128296696 | 0.924052436846666 | -1 | TRUE | FALSE | 1 | Hahn_only | -0.337 | 0.03024 | TRUE | TRUE |
| ZDHHC20 | -0.389456896 | 8.35205E-12 | -0.0316671191095466 | 0.924405046362766 | -1 | TRUE | FALSE | 1 | Hahn_only | -0.034 | 0.5899 | TRUE | FALSE |
| PLCB3 | -0.146753613 | 0.012133884 | -0.037141972114773 | 0.912301888534386 | -1 | TRUE | FALSE | 1 | Hahn_only | 0.077 | 0.6353 | FALSE | FALSE |
| ZDHHC4 | -0.137043052 | 0.001328299 | -0.0364722988908102 | 0.923174859545835 | -1 | TRUE | FALSE | 1 | Hahn_only | -0.057 | 0.6591 | TRUE | FALSE |
| MYL6 | -0.247177554 | 0.00102015 | -0.0443456673856346 | 0.923627360071494 | -1 | TRUE | FALSE | 1 | Hahn_only | -1.108 | 0.000002004 | TRUE | TRUE |
| AC009053.2 | -0.401674534 | 0.004936871 | -0.224697793455165 | 0.920146614903879 | -1 | TRUE | FALSE | 1 | Hahn_only | | | | FALSE |
| FAM20A | -0.33157271 | 0.010643419 | -0.0726830605737795 | 0.915085702123708 | -1 | TRUE | FALSE | 1 | Hahn_only | -0.137 | 0.4737 | TRUE | FALSE |
| PRUNE1 | 0.140393677 | 0.036153561 | 0.0370043349850317 | 0.889653850046947 | 1 | TRUE | FALSE | 1 | Hahn_only | -0.035 | 0.7947 | FALSE | FALSE |
| CHRM2 | 0.411733042 | 0.001124239 | 0.0407623912458005 | 0.925228504989895 | 1 | TRUE | FALSE | 1 | Hahn_only | 0.511 | 0.05557 | TRUE | FALSE |
| LIN52 | -0.150586029 | 0.021053302 | -0.0510066244310567 | 0.905710128746046 | -1 | TRUE | FALSE | 1 | Hahn_only | -0.153 | 0.03321 | TRUE | TRUE |
| PHF19 | 0.233389879 | 0.0000906609 | 0.0384550629031929 | 0.926677808921966 | 1 | TRUE | FALSE | 1 | Hahn_only | 0.045 | 0.8336 | TRUE | FALSE |
| ARL6IP6 | 0.258295827 | 0.0000194541 | 0.0746869226117287 | 0.926905928722676 | 1 | TRUE | FALSE | 1 | Hahn_only | 0.211 | 0.005313 | TRUE | TRUE |
| ZNF542P | -0.139855833 | 0.007124549 | -0.0416815239263089 | 0.919912207069555 | -1 | TRUE | FALSE | 1 | Hahn_only | | | | FALSE |
| IFIH1 | 0.593304585 | 0.000000140577 | 0.0652327486714054 | 0.927234185034352 | 1 | TRUE | FALSE | 1 | Hahn_only | 1.012 | 0.000004268 | TRUE | TRUE |
| ZNF765 | -0.512151565 | 7.12401E-19 | -0.0398585279846241 | 0.927329733296791 | -1 | TRUE | FALSE | 1 | Hahn_only | -0.188 | 0.04055 | TRUE | TRUE |
| SMARCD2 | -0.382862093 | 1.29408E-10 | -0.0311241323169038 | 0.927329733296791 | -1 | TRUE | FALSE | 1 | Hahn_only | -0.662 | 0.000000002618 | TRUE | TRUE |
| RSAD2 | 1.276189677 | 2.21392E-13 | 0.0871474492296687 | 0.927337717322772 | 1 | TRUE | FALSE | 1 | Hahn_only | 1.329 | 0.000003173 | TRUE | TRUE |
| FABP4 | -0.636171176 | 0.000184596 | -0.0756979307881857 | 0.927269031289763 | -1 | TRUE | FALSE | 1 | Hahn_only | -1.041 | 0.00552 | TRUE | TRUE |
| FAM71F2 | 0.557877157 | 0.003631886 | 0.0640392085226655 | 0.923869549496019 | 1 | TRUE | FALSE | 1 | Hahn_only | -0.275 | 0.1035 | FALSE | FALSE |
| TRAF2 | 0.175854089 | 0.018110154 | 0.0564050757064155 | 0.909430243450852 | 1 | TRUE | FALSE | 1 | Hahn_only | 0.054 | 0.5074 | TRUE | FALSE |
| PSMD12 | -0.243239462 | 0.0000000575017 | -0.0199944990559093 | 0.927630263167792 | -1 | TRUE | FALSE | 1 | Hahn_only | -0.314 | 0.000001754 | TRUE | TRUE |
| KDM4B | -0.379808467 | 8.95692E-15 | -0.0243066314773345 | 0.928122760309536 | -1 | TRUE | FALSE | 1 | Hahn_only | -0.365 | 0.000003951 | TRUE | TRUE |
| IRF9 | 1.159785006 | 2.20479E-11 | 0.0687911715793293 | 0.928122760309536 | 1 | TRUE | FALSE | 1 | Hahn_only | 0.369 | 0.003601 | TRUE | TRUE |
| ARMC7 | 0.325394729 | 0.0000100102 | 0.0597174384540527 | 0.928122760309536 | 1 | TRUE | FALSE | 1 | Hahn_only | 0.24 | 0.01534 | TRUE | TRUE |
| NUP88 | -0.384717024 | 8.34538E-21 | -0.0303995315260009 | 0.92815916500461 | -1 | TRUE | FALSE | 1 | Hahn_only | -0.19 | 0.0003248 | TRUE | TRUE |
| DDX58 | 0.623729562 | 3.49803E-10 | 0.0675325679099685 | 0.92815916500461 | 1 | TRUE | FALSE | 1 | Hahn_only | 0.242 | 0.05494 | TRUE | FALSE |
| PLA1A | -0.736764845 | 0.0000388519 | -0.156912739722604 | 0.92815916500461 | -1 | TRUE | FALSE | 1 | Hahn_only | -0.137 | 0.7223 | TRUE | FALSE |
| TRAM2-AS1 | 0.230609759 | 0.000437359 | 0.0484343949066927 | 0.927768194379047 | 1 | TRUE | FALSE | 1 | Hahn_only | 0.135 | 0.1658 | TRUE | FALSE |
| ADGRL1 | -0.242083161 | 0.028976831 | -0.0492481579960237 | 0.899283788545642 | -1 | TRUE | FALSE | 1 | Hahn_only | -0.011 | 0.9056 | TRUE | FALSE |
| SLX4IP | 0.519492292 | 1.93647E-11 | 0.0348808713811591 | 0.928376968429485 | 1 | TRUE | FALSE | 1 | Hahn_only | 0.486 | 0.0000004538 | TRUE | TRUE |
| FNIP2 | -0.882686729 | 3.00717E-11 | -0.0419432943489964 | 0.928400329615271 | -1 | TRUE | FALSE | 1 | Hahn_only | -0.347 | 0.02282 | TRUE | TRUE |
| DUSP19 | 0.304802817 | 0.000118812 | 0.0352271185925301 | 0.928344066347087 | 1 | TRUE | FALSE | 1 | Hahn_only | 1.076 | 0.00000001686 | TRUE | TRUE |
| KIF9 | 0.269706421 | 0.000391866 | 0.0629547622627505 | 0.928122760309536 | 1 | TRUE | FALSE | 1 | Hahn_only | 0.072 | 0.4654 | TRUE | FALSE |
| SLC5A1 | -0.792180733 | 7.10007E-11 | -0.0469251806640708 | 0.928520494095962 | -1 | TRUE | FALSE | 1 | Hahn_only | -0.315 | 0.2853 | TRUE | FALSE |
| STEAP3 | -0.640079455 | 3.39902E-11 | -0.0485324848237547 | 0.928732974854047 | -1 | TRUE | FALSE | 1 | Hahn_only | 0.064 | 0.7039 | FALSE | FALSE |
| ZNF684 | 0.242047359 | 0.00128544 | 0.0446331596809144 | 0.927529877530817 | 1 | TRUE | FALSE | 1 | Hahn_only | 0.172 | 0.09993 | TRUE | FALSE |
| SEH1L | -0.344301403 | 3.61282E-13 | -0.0295181020746881 | 0.928828618758243 | -1 | TRUE | FALSE | 1 | Hahn_only | -0.377 | 0.00000679 | TRUE | TRUE |
| TRIB2 | -0.352538914 | 0.0000000140506 | -0.0308162705710135 | 0.928828618758243 | -1 | TRUE | FALSE | 1 | Hahn_only | -0.055 | 0.6565 | TRUE | FALSE |
| VPS13B | -0.260178903 | 0.0000181898 | -0.0200710616430996 | 0.928828618758243 | -1 | TRUE | FALSE | 1 | Hahn_only | 0.003 | 0.9526 | FALSE | FALSE |
| GLT8D2 | 0.548798956 | 0.0000453433 | 0.0447383957566145 | 0.928828618758243 | 1 | TRUE | FALSE | 1 | Hahn_only | 1.025 | 0.00000002696 | TRUE | TRUE |
| ZNF594 | 0.512358655 | 7.7523E-10 | 0.0328216026805456 | 0.92905584206622 | 1 | TRUE | FALSE | 1 | Hahn_only | 0.231 | 0.002588 | TRUE | TRUE |
| CMAHP | -0.431737567 | 0.000284731 | -0.0530446093898617 | 0.928828618758243 | -1 | TRUE | FALSE | 1 | Hahn_only | | | | FALSE |
| HACD4 | 0.641910809 | 0.000678748 | 0.0748988114330457 | 0.928579549138954 | 1 | TRUE | FALSE | 1 | Hahn_only | 0.157 | 0.2869 | TRUE | FALSE |
| FAM131C | -0.426985918 | 0.007283658 | -0.116258245635128 | 0.922107286851287 | -1 | TRUE | FALSE | 1 | Hahn_only | | | | FALSE |
| SGSH | 0.381520431 | 0.00000000172361 | 0.0341292660884963 | 0.929921413919734 | 1 | TRUE | FALSE | 1 | Hahn_only | 0.194 | 0.296 | TRUE | FALSE |
| ARHGAP33 | 0.963001232 | 9.74196E-12 | 0.055385300186884 | 0.929985912597966 | 1 | TRUE | FALSE | 1 | Hahn_only | 0.455 | 0.01054 | TRUE | TRUE |
| NSFL1C | 0.118131094 | 0.006259824 | 0.022847997579413 | 0.923880759372952 | 1 | TRUE | FALSE | 1 | Hahn_only | -0.139 | 0.01487 | FALSE | TRUE |
| TRAM1L1 | 0.978877443 | 0.000000115534 | 0.128617742379068 | 0.930148433614049 | 1 | TRUE | FALSE | 1 | Hahn_only | | | | FALSE |
| FZD7 | 0.945983458 | 2.39726E-26 | 0.032151453684883 | 0.930203854098375 | 1 | TRUE | FALSE | 1 | Hahn_only | 0.811 | 0.06314 | TRUE | FALSE |
| NECTIN3 | -0.617745129 | 5.15647E-15 | -0.0416443958681773 | 0.930244031034456 | -1 | TRUE | FALSE | 1 | Hahn_only | 0.09 | 0.3087 | FALSE | FALSE |
| CORO1C | -0.43179764 | 1.48169E-11 | -0.0332868229301466 | 0.930244031034456 | -1 | TRUE | FALSE | 1 | Hahn_only | -0.247 | 0.006107 | TRUE | TRUE |
| OTUD7A | -0.697369794 | 0.000000131066 | -0.0608631250233155 | 0.930244031034456 | -1 | TRUE | FALSE | 1 | Hahn_only | -0.261 | 0.01328 | TRUE | TRUE |
| TMBIM1 | -0.293912938 | 0.00000155126 | -0.0214886293891669 | 0.930244031034456 | -1 | TRUE | FALSE | 1 | Hahn_only | -0.519 | 0.00003021 | TRUE | TRUE |
| PATL1 | -0.371951347 | 1.646E-18 | -0.0195268906420424 | 0.93040866935618 | -1 | TRUE | FALSE | 1 | Hahn_only | -0.029 | 0.6765 | TRUE | FALSE |
| YWHAE | -0.188421475 | 0.000000153472 | -0.0146057130790828 | 0.930431116126706 | -1 | TRUE | FALSE | 1 | Hahn_only | -0.185 | 0.00005213 | TRUE | TRUE |

| gene | hahn_logFC | hahn_padj | meyer_logFC | meyer_FDR | direction | sig_hahn | sig_meyer | n_sig_bulk | sig_source | sc_logFC_pseudobulk | sc_adjP_pseudobulk | sc_same_direction | sc_sig_adjP_lt0.05 |
|---|---|---|---|---|---|---|---|---|---|---|---|---|---|
| INPP5K | -0.442245298 | 1.67133E-22 | -0.0287869709251051 | 0.930728467307664 | -1 | TRUE | FALSE | 1 | Hahn_only | -0.135 | 0.1026 | TRUE | FALSE |
| TLR4 | -0.561171245 | 0.000000169277 | -0.0346094577088588 | 0.930728467307664 | -1 | TRUE | FALSE | 1 | Hahn_only | 0.154 | 0.3996 | FALSE | FALSE |
| EXOC3L1 | 0.657250601 | 0.000000169867 | 0.0578001046349159 | 0.930728467307664 | 1 | TRUE | FALSE | 1 | Hahn_only | 0.708 | 0.004646 | TRUE | TRUE |
| SLC23A2 | 0.18618384 | 0.002382199 | 0.0276472190209971 | 0.928515004217137 | 1 | TRUE | FALSE | 1 | Hahn_only | 0.205 | 0.002156 | TRUE | TRUE |
| TRAK1 | 0.278083006 | 0.0000030807 | 0.0177978360210617 | 0.930938659562805 | 1 | TRUE | FALSE | 1 | Hahn_only | 0.351 | 0.0000507 | TRUE | TRUE |
| AL137003.1 | 0.496912634 | 0.00000902162 | 0.108651467816128 | 0.930938659562805 | 1 | TRUE | FALSE | 1 | Hahn_only | | | | FALSE |
| ZNF107 | 0.447522557 | 0.00017827 | 0.0440443627598361 | 0.930938659562805 | 1 | TRUE | FALSE | 1 | Hahn_only | 0.468 | 0.0003757 | TRUE | TRUE |
| IFNGR2 | 0.132684037 | 0.001614617 | 0.021946742093725 | 0.929579631549025 | 1 | TRUE | FALSE | 1 | Hahn_only | -0.134 | 0.008915 | FALSE | TRUE |
| SMIM20 | 0.271872131 | 0.0000267942 | 0.0346523669896113 | 0.931231990290299 | 1 | TRUE | FALSE | 1 | Hahn_only | 0.403 | 0.003168 | TRUE | TRUE |
| MOCS1 | -0.696069617 | 1.6743E-31 | -0.0329366082849371 | 0.931309352600309 | -1 | TRUE | FALSE | 1 | Hahn_only | -0.97 | 0.000000001696 | TRUE | TRUE |
| MIEF1 | -0.30939364 | 1.79188E-12 | -0.025219749533147 | 0.931309352600309 | -1 | TRUE | FALSE | 1 | Hahn_only | -0.13 | 0.1923 | TRUE | FALSE |
| PECR | 0.651379024 | 0.00000000888592 | 0.0579116358303941 | 0.931309352600309 | 1 | TRUE | FALSE | 1 | Hahn_only | 0.211 | 0.4649 | TRUE | FALSE |
| RBBP6 | -0.211543979 | 0.0000145248 | -0.019341502840174 | 0.931309352600309 | -1 | TRUE | FALSE | 1 | Hahn_only | 0.047 | 0.3723 | FALSE | FALSE |
| CIB1 | 0.157318022 | 0.010357281 | 0.0537739332363458 | 0.921021735871243 | 1 | TRUE | FALSE | 1 | Hahn_only | | | | FALSE |
| C19orf12 | -0.382536699 | 4.19617E-12 | -0.0309577488282419 | 0.931492909954005 | -1 | TRUE | FALSE | 1 | Hahn_only | -0.343 | 0.0007184 | TRUE | TRUE |
| POMK | -0.954507144 | 0.00000000562545 | -0.0413387142515948 | 0.931492909954005 | -1 | TRUE | FALSE | 1 | Hahn_only | 0.22 | 0.02153 | FALSE | TRUE |
| NR3C1 | 0.268202921 | 0.00000389076 | 0.0199058544134252 | 0.931492909954005 | 1 | TRUE | FALSE | 1 | Hahn_only | 0.685 | 8.801E-11 | TRUE | TRUE |
| SMPD2 | -0.317622125 | 0.0000432875 | -0.0757614216781153 | 0.931492909954005 | -1 | TRUE | FALSE | 1 | Hahn_only | -0.163 | 0.3608 | TRUE | FALSE |
| TBC1D8 | -0.390766865 | 0.000000215346 | -0.019354115113851 | 0.93163604580041 | -1 | TRUE | FALSE | 1 | Hahn_only | -0.231 | 0.04653 | TRUE | TRUE |
| CRAMP1 | 0.176750488 | 0.002958215 | 0.0274379628589769 | 0.928828618758243 | 1 | TRUE | FALSE | 1 | Hahn_only | 0.019 | 0.7042 | TRUE | FALSE |
| TPD52L2 | 0.095248369 | 0.007949827 | 0.0223349881311106 | 0.923880759372952 | 1 | TRUE | FALSE | 1 | Hahn_only | -0.082 | 0.2249 | FALSE | FALSE |
| CCL2 | -1.47132154 | 1.78382E-10 | -0.11689727493853 | 0.932048502326275 | -1 | TRUE | FALSE | 1 | Hahn_only | -1.749 | 0.00009377 | TRUE | TRUE |
| TBCB | 0.209092381 | 0.001887199 | 0.0424003239376863 | 0.930244031034456 | 1 | TRUE | FALSE | 1 | Hahn_only | 0.063 | 0.5883 | TRUE | FALSE |
| NREP | 1.604509088 | 1.11153E-31 | 0.0585832907040919 | 0.932182352646745 | 1 | TRUE | FALSE | 1 | Hahn_only | 1.348 | 4.873E-10 | TRUE | TRUE |
| FBL | -0.140315556 | 0.024744718 | -0.0479480647910594 | 0.907459739397319 | -1 | TRUE | FALSE | 1 | Hahn_only | -0.394 | 0.001269 | TRUE | TRUE |
| ACAA2 | -0.204049402 | 0.015082279 | -0.0498346541941424 | 0.917387686319649 | -1 | TRUE | FALSE | 1 | Hahn_only | -0.665 | 0.000168 | TRUE | TRUE |
| CISD1 | -0.182525895 | 0.001069869 | -0.0287753676819107 | 0.931492909954005 | -1 | TRUE | FALSE | 1 | Hahn_only | -0.126 | 0.4256 | TRUE | FALSE |
| ARIH2 | -0.19463135 | 0.013356789 | -0.0289914360837729 | 0.919912207069555 | -1 | TRUE | FALSE | 1 | Hahn_only | -0.4 | 0.01103 | TRUE | TRUE |
| TM7SF3 | 0.173954331 | 0.001038764 | 0.0249283692413639 | 0.932267915459427 | 1 | TRUE | FALSE | 1 | Hahn_only | 0.359 | 0.0001099 | TRUE | TRUE |
| PHF3 | -0.320573248 | 0.0000682663 | -0.0154609553178191 | 0.933331363009998 | -1 | TRUE | FALSE | 1 | Hahn_only | -0.131 | 0.05177 | TRUE | FALSE |
| BRD4 | -0.641630906 | 1.0658E-30 | -0.0204828496523629 | 0.93361307902194 | -1 | TRUE | FALSE | 1 | Hahn_only | -0.309 | 0.000000009016 | TRUE | TRUE |
| SMN1 | 0.317709426 | 0.002174751 | 0.0884582038186924 | 0.931492909954005 | 1 | TRUE | FALSE | 1 | Hahn_only | 0.049 | 0.7796 | TRUE | FALSE |
| ZMYM6 | 0.156757056 | 0.024714903 | 0.0460736498267735 | 0.909258266326602 | 1 | TRUE | FALSE | 1 | Hahn_only | 0.035 | 0.4785 | TRUE | FALSE |
| FOXS1 | 0.97182204 | 0.00000011244 | 0.101545325620461 | 0.934417506659662 | 1 | TRUE | FALSE | 1 | Hahn_only | | | | FALSE |
| CDK14 | -0.431908313 | 0.000000925619 | -0.0295272660774765 | 0.934831093278777 | -1 | TRUE | FALSE | 1 | Hahn_only | -0.284 | 0.0009131 | TRUE | TRUE |
| APBB2 | -0.179083312 | 0.013502011 | -0.0308329410026587 | 0.921351992921069 | -1 | TRUE | FALSE | 1 | Hahn_only | 0.009 | 0.9586 | FALSE | FALSE |
| COL9A1 | 2.402901319 | 3.70972E-21 | 0.140140718631234 | 0.934952352790622 | 1 | TRUE | FALSE | 1 | Hahn_only | 1.94 | 0.00000001137 | TRUE | TRUE |
| TP53BP1 | -0.138075058 | 0.01844433 | -0.0234644000775347 | 0.91667012978332 | -1 | TRUE | FALSE | 1 | Hahn_only | 0.138 | 0.05405 | FALSE | FALSE |
| FAM13A-AS1 | 0.493126857 | 0.006340148 | 0.040584361512042 | 0.928828618758243 | 1 | TRUE | FALSE | 1 | Hahn_only | -0.069 | 0.4704 | FALSE | FALSE |
| POLG2 | 0.459540927 | 0.00000000745313 | 0.0372724228427954 | 0.935193490122459 | 1 | TRUE | FALSE | 1 | Hahn_only | 0.037 | 0.5992 | TRUE | FALSE |
| KCNJ8 | -0.578301987 | 0.0000000012009 | -0.0267705718626955 | 0.935309760569834 | -1 | TRUE | FALSE | 1 | Hahn_only | -0.285 | 0.2088 | TRUE | FALSE |
| SMARCE1 | 0.168058604 | 0.030484044 | 0.0291115113514232 | 0.905147625787223 | 1 | TRUE | FALSE | 1 | Hahn_only | -0.14 | 0.01262 | FALSE | TRUE |
| PLAGL1 | 0.806856653 | 8.41426E-16 | 0.0400397585365018 | 0.935671689271545 | 1 | TRUE | FALSE | 1 | Hahn_only | 0.717 | 0.00001979 | TRUE | TRUE |
| KDM2A | -0.177479306 | 0.000352383 | -0.0149524818324858 | 0.935473709966006 | -1 | TRUE | FALSE | 1 | Hahn_only | -0.123 | 0.002335 | TRUE | TRUE |
| GRPEL2 | 0.221469919 | 0.004469155 | 0.043256365980397 | 0.931492909954005 | 1 | TRUE | FALSE | 1 | Hahn_only | 0.515 | 0.01649 | TRUE | TRUE |
| C11orf74 | 0.121190994 | 0.03313697 | 0.0340000159106181 | 0.902831631192354 | 1 | TRUE | FALSE | 1 | Hahn_only | 0.472 | 0.00008426 | TRUE | TRUE |
| TINAGL1 | -0.641580923 | 1.71368E-23 | -0.0335698729404493 | 0.936257298923056 | -1 | TRUE | FALSE | 1 | Hahn_only | -0.894 | 0.00000108 | TRUE | TRUE |
| ARID1B | -0.305594543 | 1.1449E-10 | -0.0143998746731902 | 0.936257298923056 | -1 | TRUE | FALSE | 1 | Hahn_only | -0.003 | 0.9417 | TRUE | FALSE |
| OMA1 | 0.392820576 | 6.70408E-10 | 0.0304590717079264 | 0.936257298923056 | 1 | TRUE | FALSE | 1 | Hahn_only | | | | FALSE |
| THOC2 | -0.243090102 | 0.0000000121965 | -0.0152507160516332 | 0.936257298923056 | -1 | TRUE | FALSE | 1 | Hahn_only | -0.179 | 0.00002216 | TRUE | TRUE |
| RGCC | -0.852252653 | 1.72376E-13 | -0.0414369779727008 | 0.936484036737686 | -1 | TRUE | FALSE | 1 | Hahn_only | -0.631 | 0.02537 | TRUE | TRUE |
| BRICD5 | 0.682918662 | 0.0000430016 | 0.0600311615676043 | 0.936520245162852 | 1 | TRUE | FALSE | 1 | Hahn_only | -0.318 | 0.1035 | FALSE | FALSE |
| ARL8A | -0.180701993 | 0.000138956 | -0.0263127204051466 | 0.936484036737686 | -1 | TRUE | FALSE | 1 | Hahn_only | -0.365 | 0.0000008662 | TRUE | TRUE |
| C3orf62 | 0.365824134 | 0.000206051 | 0.0408313260612485 | 0.936484036737686 | 1 | TRUE | FALSE | 1 | Hahn_only | -0.031 | 0.7326 | FALSE | FALSE |
| PDCD2L | 0.392400863 | 0.00021592 | 0.066404162980881 | 0.936484036737686 | 1 | TRUE | FALSE | 1 | Hahn_only | 0.291 | 0.02248 | TRUE | TRUE |
| MEF2C | 0.160201781 | 0.010563251 | 0.0205205296895982 | 0.926264005401656 | 1 | TRUE | FALSE | 1 | Hahn_only | 0.467 | 0.00003304 | TRUE | TRUE |

| gene | hahn_logFC | hahn_padj | meyer_logFC | meyer_FDR | direction | sig_hahn | sig_meyer | n_sig_bulk | sig_source | sc_logFC_pseudobulk | sc_adjP_pseudobulk | sc_same_direction | sc_sig_adjP_lt0.05 |
|---|---|---|---|---|---|---|---|---|---|---|---|---|---|
| SUSD5 | -0.706987172 | 0.009678516 | -0.174754305292307 | 0.927329733296791 | -1 | TRUE | FALSE | 1 | Hahn_only | 0.154 | 0.691 | FALSE | FALSE |
| DOCK11 | -0.416075824 | 0.001912845 | -0.0582167320936519 | 0.935154922405124 | -1 | TRUE | FALSE | 1 | Hahn_only | -0.233 | 0.1653 | TRUE | FALSE |
| FAH | 0.270522465 | 0.008310536 | 0.0688853678022053 | 0.928828618758243 | 1 | TRUE | FALSE | 1 | Hahn_only | -0.435 | 0.007057 | FALSE | TRUE |
| REXO1 | -0.131300642 | 0.008383183 | -0.028171796549275 | 0.928828618758243 | -1 | TRUE | FALSE | 1 | Hahn_only | -0.176 | 0.02177 | TRUE | TRUE |
| MRPS30 | -0.193225773 | 0.002436897 | -0.0285036357377806 | 0.934841483567722 | -1 | TRUE | FALSE | 1 | Hahn_only | -0.221 | 0.1862 | TRUE | FALSE |
| FCN3 | -3.498162206 | 6.49331E-95 | -0.0959869685188985 | 0.937335645909878 | -1 | TRUE | FALSE | 1 | Hahn_only | -2.431 | 0.000000003675 | TRUE | TRUE |
| GPSM1 | -0.615917396 | 0.000000236117 | -0.0404667728726657 | 0.937360424342784 | -1 | TRUE | FALSE | 1 | Hahn_only | -0.38 | 0.02312 | TRUE | TRUE |
| SNX11 | -0.188224937 | 0.00000631454 | -0.0382307100277106 | 0.937657808718253 | -1 | TRUE | FALSE | 1 | Hahn_only | -0.033 | 0.7562 | TRUE | FALSE |
| EMSY | -0.134956542 | 0.006384453 | -0.0240107105740592 | 0.931309352600309 | -1 | TRUE | FALSE | 1 | Hahn_only | -0.029 | 0.5666 | TRUE | FALSE |
| KIAA1211L | -1.135593782 | 3.99635E-16 | -0.069304419971543 | 0.937942128079773 | -1 | TRUE | FALSE | 1 | Hahn_only | -0.556 | 0.006685 | TRUE | TRUE |
| MSMO1 | 0.345987382 | 0.010742152 | 0.0701892144471606 | 0.927234185034352 | 1 | TRUE | FALSE | 1 | Hahn_only | 0.383 | 0.01737 | TRUE | TRUE |
| SRP19 | -0.245201202 | 0.0000134991 | -0.0800665303117327 | 0.938107231523828 | -1 | TRUE | FALSE | 1 | Hahn_only | -0.105 | 0.03475 | TRUE | TRUE |
| BBC3 | 0.684318224 | 2.29953E-10 | 0.0551709675800782 | 0.938123429388598 | 1 | TRUE | FALSE | 1 | Hahn_only | 0.332 | 0.03497 | TRUE | TRUE |
| PNMA8A | 0.595672451 | 0.000040433 | 0.049426541748511 | 0.938107231523828 | 1 | TRUE | FALSE | 1 | Hahn_only | | | | FALSE |
| NDUFA1 | 0.164301976 | 0.002043663 | 0.032003043881591 | 0.936257298923056 | 1 | TRUE | FALSE | 1 | Hahn_only | | | | FALSE |
| OGDH | -0.505808025 | 1.04907E-20 | -0.0190763292270551 | 0.938456117604296 | -1 | TRUE | FALSE | 1 | Hahn_only | -0.321 | 0.002981 | TRUE | TRUE |
| POLR2G | 0.378612659 | 2.83058E-13 | 0.0324986900043462 | 0.938459887019035 | 1 | TRUE | FALSE | 1 | Hahn_only | -0.137 | 0.3664 | FALSE | FALSE |
| SUSD2 | -0.684921213 | 0.0000306086 | -0.0781958568624705 | 0.938459887019035 | -1 | TRUE | FALSE | 1 | Hahn_only | | | | FALSE |
| PRKD1 | -0.345201472 | 0.000204923 | -0.0393366971335676 | 0.938459887019035 | -1 | TRUE | FALSE | 1 | Hahn_only | -0.107 | 0.5392 | TRUE | FALSE |
| CSTF3 | 0.21759743 | 0.00000820384 | 0.027570741199793 | 0.938884822349195 | 1 | TRUE | FALSE | 1 | Hahn_only | 0.009 | 0.8784 | TRUE | FALSE |
| AK2 | -0.132076523 | 0.000320392 | -0.0226462410044003 | 0.93872359050055 | -1 | TRUE | FALSE | 1 | Hahn_only | -0.295 | 0.0002604 | TRUE | TRUE |
| SEM1 | 0.123943573 | 0.011856201 | 0.0243540167045074 | 0.927337717322772 | 1 | TRUE | FALSE | 1 | Hahn_only | 0.198 | 0.02848 | TRUE | TRUE |
| ZNF142 | -0.244884416 | 0.0000338059 | -0.021163251461158 | 0.939181205713909 | -1 | TRUE | FALSE | 1 | Hahn_only | 0.162 | 0.007554 | FALSE | TRUE |
| AC005261.2 | 0.415686684 | 0.000172554 | 0.0201009771718639 | 0.939182151047924 | 1 | TRUE | FALSE | 1 | Hahn_only | | | | FALSE |
| SSH3 | 0.121184846 | 0.0115093 | 0.0463210709634737 | 0.928122760309536 | 1 | TRUE | FALSE | 1 | Hahn_only | -0.136 | 0.1836 | FALSE | FALSE |
| PPP1R13B | -0.35640268 | 0.000000126899 | -0.0170095062683765 | 0.939812271541632 | -1 | TRUE | FALSE | 1 | Hahn_only | -0.338 | 0.009308 | TRUE | TRUE |
| GCOM1 | -0.643931175 | 2.63581E-10 | -0.0250125717287197 | 0.940048198572471 | -1 | TRUE | FALSE | 1 | Hahn_only | 0.048 | 0.8399 | FALSE | FALSE |
| DDX19A | 0.139155774 | 0.001905907 | 0.0253043712428681 | 0.938189338636587 | 1 | TRUE | FALSE | 1 | Hahn_only | -0.187 | 0.0003928 | FALSE | TRUE |
| COMMD6 | 0.138480516 | 0.031046253 | 0.0441629688827352 | 0.909161990767595 | 1 | TRUE | FALSE | 1 | Hahn_only | 0.809 | 0.008709 | TRUE | TRUE |
| DNAJB2 | 0.264354899 | 0.00000014671 | 0.0215236370963756 | 0.940268939244602 | 1 | TRUE | FALSE | 1 | Hahn_only | 0.168 | 0.216 | TRUE | FALSE |
| SEC16A | -0.313347424 | 7.61338E-14 | -0.0174401051238704 | 0.940325950063847 | -1 | TRUE | FALSE | 1 | Hahn_only | -0.214 | 0.0013 | TRUE | TRUE |
| PLEKHH3 | 0.443243162 | 0.00000300011 | 0.0444566627610773 | 0.940325950063847 | 1 | TRUE | FALSE | 1 | Hahn_only | 0.312 | 0.00596 | TRUE | TRUE |
| MROH7 | 0.616452663 | 0.005451664 | 0.077771983421974 | 0.934908180895823 | 1 | TRUE | FALSE | 1 | Hahn_only | 0.46 | 0.1481 | TRUE | FALSE |
| ANKRD13D | 0.365618121 | 0.0000236039 | 0.0339512795385761 | 0.940536041576831 | 1 | TRUE | FALSE | 1 | Hahn_only | 0.107 | 0.3333 | TRUE | FALSE |
| FAM189A2 | 0.498780099 | 0.00000000257785 | 0.0264538135819624 | 0.940585766503723 | 1 | TRUE | FALSE | 1 | Hahn_only | 0.546 | 0.004526 | TRUE | TRUE |
| CHMP3 | -0.169512854 | 0.0000579946 | -0.0181562036405622 | 0.94075378235904 | -1 | TRUE | FALSE | 1 | Hahn_only | -0.132 | 0.008574 | TRUE | TRUE |
| ID3 | -0.641612904 | 7.45318E-14 | -0.0454170627487639 | 0.94082070339549 | -1 | TRUE | FALSE | 1 | Hahn_only | -0.691 | 0.002037 | TRUE | TRUE |
| ACTR6 | 0.1477751 | 0.01213271 | 0.0338451390587566 | 0.928828618758243 | 1 | TRUE | FALSE | 1 | Hahn_only | 0.062 | 0.4906 | TRUE | FALSE |
| CPM | -2.341790336 | 8.62277E-74 | -0.0753422611810758 | 0.940966442219676 | -1 | TRUE | FALSE | 1 | Hahn_only | -1.922 | 3.497E-15 | TRUE | TRUE |
| HAPLN1 | 1.304080553 | 0.0000268949 | 0.213210444443124 | 0.941006857638277 | 1 | TRUE | FALSE | 1 | Hahn_only | 1.738 | 0.0001438 | TRUE | TRUE |
| NDUFAF6 | 0.129531691 | 0.035520328 | 0.0491491141181337 | 0.906241290103624 | 1 | TRUE | FALSE | 1 | Hahn_only | 0.201 | 0.008088 | TRUE | TRUE |
| SCMH1 | -0.201784502 | 0.00000109661 | -0.0217276231271519 | 0.941792160694116 | -1 | TRUE | FALSE | 1 | Hahn_only | -0.006 | 0.9147 | TRUE | FALSE |
| HILPDA | -0.279634203 | 0.019485815 | -0.116186779643529 | 0.922392879650059 | -1 | TRUE | FALSE | 1 | Hahn_only | -0.579 | 0.03092 | TRUE | TRUE |
| PLAUR | -0.684416606 | 0.00019602 | -0.119959801183978 | 0.941710266580147 | -1 | TRUE | FALSE | 1 | Hahn_only | -0.26 | 0.2377 | TRUE | FALSE |
| NFAT5 | -0.262556753 | 0.002467489 | -0.018198428092525 | 0.939450449007588 | -1 | TRUE | FALSE | 1 | Hahn_only | 0.157 | 0.002212 | FALSE | TRUE |
| AC020909.2 | 1.215606295 | 0.0000114175 | 0.145459761975799 | 0.942093214863338 | 1 | TRUE | FALSE | 1 | Hahn_only | 0.203 | 0.4848 | TRUE | FALSE |
| VPS54 | -0.285026048 | 7.61338E-14 | -0.0202205852420179 | 0.942184322526093 | -1 | TRUE | FALSE | 1 | Hahn_only | -0.161 | 0.0001702 | TRUE | TRUE |
| RPIA | 0.336184861 | 1.91118E-12 | 0.0344798000008818 | 0.942184322526093 | 1 | TRUE | FALSE | 1 | Hahn_only | 0.127 | 0.06372 | TRUE | FALSE |
| ATP1A1 | -0.824020565 | 1.49473E-22 | -0.0311308464366089 | 0.942215298743479 | -1 | TRUE | FALSE | 1 | Hahn_only | -0.999 | 0.00000002376 | TRUE | TRUE |
| FLNA | -0.219594168 | 0.013992202 | -0.0427672284013388 | 0.928344066347087 | -1 | TRUE | FALSE | 1 | Hahn_only | 0.176 | 0.2449 | FALSE | FALSE |
| METTL4 | -0.133673844 | 0.043892363 | -0.0534383344020282 | 0.898472722565425 | -1 | TRUE | FALSE | 1 | Hahn_only | 0.187 | 0.02059 | FALSE | TRUE |
| AC125807.2 | -1.324811451 | 1.01855E-26 | -0.058163162017146 | 0.942795594050121 | -1 | TRUE | FALSE | 1 | Hahn_only | | | | FALSE |
| PPFIA1 | -0.557732236 | 1.22767E-40 | -0.0138727320632891 | 0.942795594050121 | -1 | TRUE | FALSE | 1 | Hahn_only | -0.218 | 0.00002543 | TRUE | TRUE |
| DYM | -0.283475088 | 3.32094E-13 | -0.0156523858028069 | 0.942801798488794 | -1 | TRUE | FALSE | 1 | Hahn_only | 0.002 | 0.9787 | FALSE | FALSE |
| TMEM151B | -2.378621589 | 0.000000702123 | -0.200809785770302 | 0.942801798488794 | -1 | TRUE | FALSE | 1 | Hahn_only | -0.126 | 0.389 | TRUE | FALSE |
| LDLRAD3 | -0.821630067 | 1.92134E-10 | -0.0583429453363419 | 0.942992350463129 | -1 | TRUE | FALSE | 1 | Hahn_only | -0.402 | 0.02718 | TRUE | TRUE |

| gene | hahn_logFC | hahn_padj | meyer_logFC | meyer_FDR | direction | sig_hahn | sig_meyer | n_sig_bulk | sig_source | sc_logFC_pseudobulk | sc_adjP_pseudobulk | sc_same_direction | sc_sig_adjP_lt0.05 |
|---|---|---|---|---|---|---|---|---|---|---|---|---|---|
| RPA3 | 0.34257991 | 0.00000503625 | 0.0449757070611094 | 0.942992350463129 | 1 | TRUE | FALSE | 1 | Hahn_only | 0.193 | 0.152 | TRUE | FALSE |
| PLCL2 | -0.336780911 | 0.002424765 | -0.0274440682156061 | 0.940585766503723 | -1 | TRUE | FALSE | 1 | Hahn_only | -0.168 | 0.3488 | TRUE | FALSE |
| C1orf174 | 0.260336693 | 0.0000505482 | 0.0351753216773729 | 0.942992350463129 | 1 | TRUE | FALSE | 1 | Hahn_only | 0.204 | 0.2013 | TRUE | FALSE |
| ABHD11 | 0.813640182 | 4.11494E-26 | 0.0298956865599562 | 0.943068061026601 | 1 | TRUE | FALSE | 1 | Hahn_only | 0.042 | 0.8141 | TRUE | FALSE |
| PALD1 | 0.171863864 | 0.020993503 | 0.0397308256182453 | 0.922107286851287 | 1 | TRUE | FALSE | 1 | Hahn_only | 0.324 | 0.02279 | TRUE | TRUE |
| C4B | -1.03830378 | 0.00000282337 | -0.111048989025391 | 0.943118248549233 | -1 | TRUE | FALSE | 1 | Hahn_only | | | | FALSE |
| LMF1 | 0.240550743 | 0.028345303 | 0.0449711768966698 | 0.915019871743706 | 1 | TRUE | FALSE | 1 | Hahn_only | 0.132 | 0.02664 | TRUE | TRUE |
| ZSCAN32 | -0.095082303 | 0.039568357 | -0.0482040660042447 | 0.90385463577394 | -1 | TRUE | FALSE | 1 | Hahn_only | 0.063 | 0.4713 | FALSE | FALSE |
| EXOC3 | -0.14169041 | 0.00251835 | -0.0160767581151594 | 0.941046845649508 | -1 | TRUE | FALSE | 1 | Hahn_only | 0 | 0.9966 | FALSE | FALSE |
| HMGN2P5 | 0.69158682 | 2.68073E-14 | 0.0674574515012413 | 0.943791687417273 | 1 | TRUE | FALSE | 1 | Hahn_only | | | | FALSE |
| HDLBP | -0.299082345 | 7.8416E-13 | -0.0176073135559948 | 0.94406174681357 | -1 | TRUE | FALSE | 1 | Hahn_only | -0.111 | 0.02162 | TRUE | TRUE |
| NANS | -0.346543238 | 0.00000000216024 | -0.028049314347549 | 0.944145720846466 | -1 | TRUE | FALSE | 1 | Hahn_only | -0.262 | 0.007574 | TRUE | TRUE |
| TTC7B | -0.218263957 | 0.000000205957 | -0.0191500178504713 | 0.944543065589597 | -1 | TRUE | FALSE | 1 | Hahn_only | -0.035 | 0.5047 | TRUE | FALSE |
| SENP8 | 0.321782427 | 0.00000265419 | 0.0505549721986587 | 0.944543065589597 | 1 | TRUE | FALSE | 1 | Hahn_only | 0.308 | 0.02935 | TRUE | TRUE |
| TGFBR1 | -0.186252263 | 0.005416816 | -0.0285184724050574 | 0.93921401966352 | -1 | TRUE | FALSE | 1 | Hahn_only | 0.128 | 0.2101 | FALSE | FALSE |
| SPTBN1 | -0.141284 | 0.009916897 | -0.0163429876937937 | 0.934908180895823 | -1 | TRUE | FALSE | 1 | Hahn_only | 0.155 | 0.04489 | FALSE | TRUE |
| HAUS2 | -0.154727389 | 0.002845134 | -0.032175965537286 | 0.942184322526093 | -1 | TRUE | FALSE | 1 | Hahn_only | -0.038 | 0.6384 | TRUE | FALSE |
| TPK1 | -0.295256819 | 0.0000438783 | -0.0457288010594998 | 0.94502467011958 | -1 | TRUE | FALSE | 1 | Hahn_only | 0.145 | 0.09069 | FALSE | FALSE |
| RNF40 | -0.244786763 | 0.000000141733 | -0.0184397804248856 | 0.945139734604682 | -1 | TRUE | FALSE | 1 | Hahn_only | -0.074 | 0.2901 | TRUE | FALSE |
| FBXW5 | -0.250187372 | 0.000117029 | -0.0262081602652476 | 0.94502467011958 | -1 | TRUE | FALSE | 1 | Hahn_only | -0.541 | 0.0002816 | TRUE | TRUE |
| CEBPZ | -0.387450414 | 1.17023E-13 | -0.0211290295436717 | 0.945348871825191 | -1 | TRUE | FALSE | 1 | Hahn_only | -0.111 | 0.02896 | TRUE | TRUE |
| MRPL3 | -0.286744516 | 1.15601E-10 | -0.0178853518955931 | 0.945348871825191 | -1 | TRUE | FALSE | 1 | Hahn_only | -0.258 | 0.0002275 | TRUE | TRUE |
| MT-TQ | -1.274655446 | 2.5091E-10 | -0.0837532050179443 | 0.945348871825191 | -1 | TRUE | FALSE | 1 | Hahn_only | | | | FALSE |
| NUDT16L1 | 0.360379292 | 0.000000159774 | 0.0306980198490285 | 0.945348871825191 | 1 | TRUE | FALSE | 1 | Hahn_only | -0.095 | 0.6049 | FALSE | FALSE |
| VAMP8 | -0.599218872 | 0.0000191763 | -0.101057314194968 | 0.945348871825191 | -1 | TRUE | FALSE | 1 | Hahn_only | 0.568 | 0.004884 | FALSE | TRUE |
| SLC35A5 | 0.216472447 | 0.0000795389 | 0.0298325296012774 | 0.945348871825191 | 1 | TRUE | FALSE | 1 | Hahn_only | 0.291 | 0.000008129 | TRUE | TRUE |
| SLC22A23 | -0.40131677 | 0.0000358347 | -0.0403143226998637 | 0.945419531157319 | -1 | TRUE | FALSE | 1 | Hahn_only | 0.117 | 0.239 | FALSE | FALSE |
| AK1 | -0.310936486 | 0.000189261 | -0.0288938662707186 | 0.945487538947741 | -1 | TRUE | FALSE | 1 | Hahn_only | -0.935 | 0.0004148 | TRUE | TRUE |
| PCDHGA3 | -0.591266182 | 0.0000000930825 | -0.0294522180076795 | 0.945677144273342 | -1 | TRUE | FALSE | 1 | Hahn_only | | | | FALSE |
| GAR1 | 0.178279707 | 0.007625551 | 0.0630594755360266 | 0.938107231523828 | 1 | TRUE | FALSE | 1 | Hahn_only | 0.003 | 0.981 | TRUE | FALSE |
| HMGN3 | 0.414815992 | 1.09658E-13 | 0.024702654070114 | 0.945846356002307 | 1 | TRUE | FALSE | 1 | Hahn_only | -0.197 | 0.1263 | FALSE | FALSE |
| ACOX2 | 0.510435619 | 6.0993E-13 | 0.0232458247125734 | 0.945846356002307 | 1 | TRUE | FALSE | 1 | Hahn_only | 0.321 | 0.002935 | TRUE | TRUE |
| SLC26A6 | 0.510604995 | 0.00000360648 | 0.0333256724976693 | 0.945846356002307 | 1 | TRUE | FALSE | 1 | Hahn_only | 0.101 | 0.42 | TRUE | FALSE |
| RORA | -0.41792135 | 0.00000372709 | -0.019855186746295 | 0.945846356002307 | -1 | TRUE | FALSE | 1 | Hahn_only | 0.479 | 0.000218 | FALSE | TRUE |
| FOXRED2 | 0.443831561 | 0.0000497019 | 0.0391693728777882 | 0.945822687069267 | 1 | TRUE | FALSE | 1 | Hahn_only | 0.552 | 0.00008247 | TRUE | TRUE |
| ADNP | -0.110754967 | 0.003085512 | -0.0127519117413705 | 0.942801798488794 | -1 | TRUE | FALSE | 1 | Hahn_only | 0.087 | 0.05158 | FALSE | FALSE |
| HEXIM1 | -0.237104854 | 0.000544748 | -0.0354787473641976 | 0.945348871825191 | -1 | TRUE | FALSE | 1 | Hahn_only | -0.228 | 0.01618 | TRUE | TRUE |
| BRPF1 | -0.251572116 | 0.00000000470797 | -0.0209918839109078 | 0.945921014653767 | -1 | TRUE | FALSE | 1 | Hahn_only | -0.044 | 0.6756 | TRUE | FALSE |
| FLVCR1 | 0.245170102 | 0.039761755 | 0.0914781019795084 | 0.906241290103624 | 1 | TRUE | FALSE | 1 | Hahn_only | 0.066 | 0.4511 | TRUE | FALSE |
| SAPCD1-AS1 | 0.410940722 | 0.000785838 | 0.0908664946044346 | 0.945240468980007 | 1 | TRUE | FALSE | 1 | Hahn_only | | | | FALSE |
| PSMD4 | -0.089905999 | 0.033725738 | -0.0215277144912072 | 0.912301888534386 | -1 | TRUE | FALSE | 1 | Hahn_only | -0.05 | 0.4326 | TRUE | FALSE |
| DTNB | 0.299853581 | 0.003909458 | 0.0331568685933908 | 0.942180932994082 | 1 | TRUE | FALSE | 1 | Hahn_only | 0.241 | 0.005123 | TRUE | TRUE |
| CYS1 | 1.889944885 | 9.99343E-35 | 0.0398787681662739 | 0.946125275980257 | 1 | TRUE | FALSE | 1 | Hahn_only | 1.98 | 4.337E-10 | TRUE | TRUE |
| NSMAF | -0.231197525 | 0.00000000251025 | -0.0210271312449621 | 0.946125275980257 | -1 | TRUE | FALSE | 1 | Hahn_only | -0.103 | 0.06372 | TRUE | FALSE |
| EFCAB11 | 0.772679366 | 6.93821E-15 | 0.0663370755563742 | 0.946128629564636 | 1 | TRUE | FALSE | 1 | Hahn_only | 0.836 | 0.000000001696 | TRUE | TRUE |
| DOCK9 | -0.904202449 | 7.45129E-26 | -0.0303301755725519 | 0.9461604344219 | -1 | TRUE | FALSE | 1 | Hahn_only | -0.011 | 0.9578 | TRUE | FALSE |
| ZNF346 | 0.148067944 | 0.007430863 | 0.0319280821724197 | 0.938884822349195 | 1 | TRUE | FALSE | 1 | Hahn_only | 0.092 | 0.02611 | TRUE | TRUE |
| MTA1 | 0.227389852 | 0.0000146419 | 0.0163664967771258 | 0.946534113596654 | 1 | TRUE | FALSE | 1 | Hahn_only | -0.146 | 0.01599 | FALSE | TRUE |
| ARHGAP10 | -0.315218398 | 0.000000119705 | -0.017895333582125 | 0.946557813760727 | -1 | TRUE | FALSE | 1 | Hahn_only | -0.458 | 0.00001498 | TRUE | TRUE |
| ARRDC1-AS1 | 0.199307138 | 0.00122568 | 0.0394273884834176 | 0.945348871825191 | 1 | TRUE | FALSE | 1 | Hahn_only | -0.128 | 0.2355 | FALSE | FALSE |
| PLK2 | 0.773379018 | 2.73115E-10 | 0.0424125669648804 | 0.946691153255384 | 1 | TRUE | FALSE | 1 | Hahn_only | 0.822 | 0.0006133 | TRUE | TRUE |
| MLYCD | -0.316511779 | 0.0000267625 | -0.0316401846392482 | 0.94673575509705 | -1 | TRUE | FALSE | 1 | Hahn_only | -0.677 | 0.00006322 | TRUE | TRUE |
| CTH | -0.3180125 | 0.01034696 | -0.0671973592688344 | 0.936474344103506 | -1 | TRUE | FALSE | 1 | Hahn_only | -0.526 | 0.008346 | TRUE | TRUE |
| MDM4 | 0.312014485 | 0.001121113 | 0.0153279063390861 | 0.945846356002307 | 1 | TRUE | FALSE | 1 | Hahn_only | -0.105 | 0.01443 | FALSE | TRUE |
| MFSD1 | -0.416526993 | 5.75249E-15 | -0.022538747912021 | 0.947016916839182 | -1 | TRUE | FALSE | 1 | Hahn_only | -0.473 | 0.00000602 | TRUE | TRUE |
| CCND3 | -0.291276751 | 0.000000379205 | -0.0230386399483807 | 0.947030014064761 | -1 | TRUE | FALSE | 1 | Hahn_only | -0.214 | 0.06626 | TRUE | FALSE |

| gene | hahn_logFC | hahn_padj | meyer_logFC | meyer_FDR | direction | sig_hahn | sig_meyer | n_sig_bulk | sig_source | sc_logFC_pseudobulk | sc_adjP_pseudobulk | sc_same_direction | sc_sig_adjP_lt0.05 |
|---|---|---|---|---|---|---|---|---|---|---|---|---|---|
| ARHGAP31 | -0.555383953 | 2.77289E-16 | -0.0197838356617902 | 0.947084924380324 | -1 | TRUE | FALSE | 1 | Hahn_only | -0.066 | 0.5492 | TRUE | FALSE |
| ODF3B | 1.549896809 | 1.413E-26 | 0.0482170398730736 | 0.947121655582934 | 1 | TRUE | FALSE | 1 | Hahn_only | 0.145 | 0.4904 | TRUE | FALSE |
| SPOCK2 | 0.404441808 | 0.006713966 | 0.0895049181092644 | 0.940490811816186 | 1 | TRUE | FALSE | 1 | Hahn_only | 0.617 | 0.005206 | TRUE | TRUE |
| KIAA1143 | -0.153199367 | 0.001085474 | -0.0183721135324792 | 0.946125275980257 | -1 | TRUE | FALSE | 1 | Hahn_only | -0.041 | 0.6598 | TRUE | FALSE |
| GORAB | 0.164812738 | 0.041581728 | 0.061727307822662 | 0.905710128746046 | 1 | TRUE | FALSE | 1 | Hahn_only | -0.172 | 0.06737 | FALSE | FALSE |
| BCR | -0.674808812 | 5.97442E-36 | -0.0210847187648836 | 0.947671023517074 | -1 | TRUE | FALSE | 1 | Hahn_only | -0.085 | 0.3571 | TRUE | FALSE |
| TIMP1 | -1.262256828 | 3.75838E-15 | -0.117481737164732 | 0.947671023517074 | -1 | TRUE | FALSE | 1 | Hahn_only | -0.988 | 0.001639 | TRUE | TRUE |
| PAPSS2 | -1.045737631 | 1.85987E-13 | -0.0571281200461883 | 0.948181713269226 | -1 | TRUE | FALSE | 1 | Hahn_only | -0.371 | 0.05107 | TRUE | FALSE |
| PDXK | -0.328489712 | 0.0000000362848 | -0.0221255661094831 | 0.948181713269226 | -1 | TRUE | FALSE | 1 | Hahn_only | -0.152 | 0.1913 | TRUE | FALSE |
| NECTIN2 | -0.501150215 | 2.61528E-13 | -0.0288336638419114 | 0.948276153265059 | -1 | TRUE | FALSE | 1 | Hahn_only | -0.236 | 0.01036 | TRUE | TRUE |
| AGAP12P | 0.948502545 | 0.013537222 | 0.192750766996679 | 0.934908180895823 | 1 | TRUE | FALSE | 1 | Hahn_only | | | | FALSE |
| UBE2I | 0.104218336 | 0.002397218 | 0.0161764254932658 | 0.946125275980257 | 1 | TRUE | FALSE | 1 | Hahn_only | -0.056 | 0.4041 | FALSE | FALSE |
| UBA2 | -0.387764914 | 1.27492E-17 | -0.0144204718175996 | 0.948540060306286 | -1 | TRUE | FALSE | 1 | Hahn_only | -0.2 | 0.008114 | TRUE | TRUE |
| LSM12 | -0.336885846 | 3.601E-14 | -0.0281934438244147 | 0.948540060306286 | -1 | TRUE | FALSE | 1 | Hahn_only | -0.271 | 0.0003777 | TRUE | TRUE |
| MICALL1 | -0.32572484 | 3.24968E-10 | -0.0251380919098439 | 0.948540060306286 | -1 | TRUE | FALSE | 1 | Hahn_only | 0.043 | 0.6961 | FALSE | FALSE |
| TES | -0.522945869 | 0.00000000139698 | -0.0307961448900839 | 0.948540060306286 | -1 | TRUE | FALSE | 1 | Hahn_only | 0.179 | 0.2214 | FALSE | FALSE |
| SETX | -0.330640302 | 0.0000000110259 | -0.0127980214488731 | 0.948540060306286 | -1 | TRUE | FALSE | 1 | Hahn_only | 0.097 | 0.05557 | FALSE | FALSE |
| TMEM138 | 0.156520887 | 0.014521327 | 0.0406700031230924 | 0.93412379553635 | 1 | TRUE | FALSE | 1 | Hahn_only | -0.405 | 0.000002411 | FALSE | TRUE |
| C17orf97 | 0.624114509 | 0.003379246 | 0.089133350245483 | 0.945348871825191 | 1 | TRUE | FALSE | 1 | Hahn_only | 0.6 | 0.01142 | TRUE | TRUE |
| AC092747.4 | 0.324814461 | 0.000141081 | 0.0472248010233395 | 0.948774173218114 | 1 | TRUE | FALSE | 1 | Hahn_only | | | | FALSE |
| NFE2L1 | -0.240205413 | 0.002833951 | -0.0207079754251043 | 0.946125275980257 | -1 | TRUE | FALSE | 1 | Hahn_only | -0.157 | 0.3447 | TRUE | FALSE |
| PGM5P2 | 0.476215383 | 0.00262019 | 0.0591982859055273 | 0.946357128943531 | 1 | TRUE | FALSE | 1 | Hahn_only | | | | FALSE |
| NHLRC3 | 0.446142102 | 1.95113E-10 | 0.023872304251944 | 0.948989503299979 | 1 | TRUE | FALSE | 1 | Hahn_only | 0.278 | 0.00274 | TRUE | TRUE |
| MYO1E | -0.267684029 | 0.003701845 | -0.0298153116627306 | 0.945348871825191 | -1 | TRUE | FALSE | 1 | Hahn_only | 0.308 | 0.02408 | FALSE | TRUE |
| TMC8 | 0.766384743 | 0.000543965 | 0.0670654752403197 | 0.948540060306286 | 1 | TRUE | FALSE | 1 | Hahn_only | 0.768 | 0.001451 | TRUE | TRUE |
| ATXN7L3B | -0.129948354 | 0.000544804 | -0.0165162581149039 | 0.948540060306286 | -1 | TRUE | FALSE | 1 | Hahn_only | -0.33 | 0.06114 | TRUE | FALSE |
| CLCNKB | 0.521136056 | 0.000562003 | 0.0780407107432261 | 0.948540060306286 | 1 | TRUE | FALSE | 1 | Hahn_only | | | | FALSE |
| FGD4 | -0.400264104 | 0.000594045 | -0.0309978214399777 | 0.948540060306286 | -1 | TRUE | FALSE | 1 | Hahn_only | -0.516 | 0.00002729 | TRUE | TRUE |
| TOMM7 | 0.20711382 | 0.000597182 | 0.0192296753348621 | 0.948540060306286 | 1 | TRUE | FALSE | 1 | Hahn_only | | | | FALSE |
| PSMA2 | 0.15744534 | 0.028419549 | 0.0829896105379021 | 0.920723289499316 | 1 | TRUE | FALSE | 1 | Hahn_only | -0.221 | 0.07605 | FALSE | FALSE |
| BEX3 | 0.566114533 | 3.41425E-19 | 0.0204551494230441 | 0.949289789376381 | 1 | TRUE | FALSE | 1 | Hahn_only | 0.21 | 0.5165 | TRUE | FALSE |
| FTSJ3 | -0.325987147 | 0.00000000126818 | -0.0207795424084037 | 0.949289789376381 | -1 | TRUE | FALSE | 1 | Hahn_only | -0.184 | 0.0162 | TRUE | TRUE |
| LYRM1 | -0.281356384 | 0.0000196759 | -0.0214602415140161 | 0.949289789376381 | -1 | TRUE | FALSE | 1 | Hahn_only | 0.121 | 0.1668 | FALSE | FALSE |
| MOB1B | 0.197866779 | 0.015702191 | 0.0263883835249221 | 0.93361307902194 | 1 | TRUE | FALSE | 1 | Hahn_only | 0.04 | 0.6131 | TRUE | FALSE |
| RCOR2 | 0.556290143 | 0.0000536149 | 0.0528152598530349 | 0.949289789376381 | 1 | TRUE | FALSE | 1 | Hahn_only | 0.661 | 0.0006114 | TRUE | TRUE |
| SF3A2 | 0.214458164 | 0.000854618 | 0.0218320707846513 | 0.948636267981016 | 1 | TRUE | FALSE | 1 | Hahn_only | 0.088 | 0.2702 | TRUE | FALSE |
| CARD8 | 0.397232708 | 0.000000140342 | 0.0252579235687643 | 0.949553475602655 | 1 | TRUE | FALSE | 1 | Hahn_only | 0.615 | 0.00001745 | TRUE | TRUE |
| CNNM2 | -0.352878394 | 0.000265699 | -0.0214048129377889 | 0.949289789376381 | -1 | TRUE | FALSE | 1 | Hahn_only | 0.129 | 0.1779 | FALSE | FALSE |
| HSPA9 | -0.199038915 | 0.00000293814 | -0.0175191072778934 | 0.949559115850874 | -1 | TRUE | FALSE | 1 | Hahn_only | -0.31 | 0.00001428 | TRUE | TRUE |
| ARV1 | 0.114467529 | 0.018511327 | 0.0334947083943776 | 0.931446279477378 | 1 | TRUE | FALSE | 1 | Hahn_only | -0.054 | 0.5547 | FALSE | FALSE |
| TFPT | 0.164683714 | 0.01031773 | 0.0431311997612746 | 0.93974215218548 | 1 | TRUE | FALSE | 1 | Hahn_only | -0.298 | 0.00246 | FALSE | TRUE |
| ABHD12 | -0.459486815 | 6.93159E-13 | -0.0425840083216447 | 0.950079928254755 | -1 | TRUE | FALSE | 1 | Hahn_only | -0.25 | 0.000003916 | TRUE | TRUE |
| TMEM17 | 0.473704946 | 0.000000254907 | 0.0769702767165876 | 0.950079928254755 | 1 | TRUE | FALSE | 1 | Hahn_only | 0.543 | 0.03731 | TRUE | TRUE |
| RDH10 | -0.756033386 | 2.98176E-14 | -0.0366779506486423 | 0.950085117293715 | -1 | TRUE | FALSE | 1 | Hahn_only | -0.862 | 0.0001408 | TRUE | TRUE |
| ZNF418 | 0.525448285 | 3.24406E-12 | 0.0296472008803247 | 0.950085117293715 | 1 | TRUE | FALSE | 1 | Hahn_only | 0.12 | 0.1929 | TRUE | FALSE |
| IFT20 | 0.257285883 | 0.001839159 | 0.0395024357301953 | 0.948540060306286 | 1 | TRUE | FALSE | 1 | Hahn_only | 0.042 | 0.6657 | TRUE | FALSE |
| ZBTB18 | -0.373810348 | 6.35444E-12 | -0.0246658462283909 | 0.950380685956269 | -1 | TRUE | FALSE | 1 | Hahn_only | -0.123 | 0.458 | TRUE | FALSE |
| BABAM1 | 0.162623085 | 0.014058913 | 0.0505930577274528 | 0.936484036737686 | 1 | TRUE | FALSE | 1 | Hahn_only | -0.113 | 0.08001 | FALSE | FALSE |
| AL451165.2 | 0.322367552 | 0.001022438 | 0.0597461355682078 | 0.949553475602655 | 1 | TRUE | FALSE | 1 | Hahn_only | | | | FALSE |
| MTERF3 | -0.185018427 | 0.010099159 | -0.0360627456130404 | 0.94070871095091 | -1 | TRUE | FALSE | 1 | Hahn_only | -0.195 | 0.02541 | TRUE | TRUE |
| CBLN1 | -0.8624436 | 0.000688359 | -0.0925911470904332 | 0.950589888678532 | -1 | TRUE | FALSE | 1 | Hahn_only | | | | FALSE |
| AMN1 | -0.21212328 | 0.002767336 | -0.0279322998907233 | 0.948540060306286 | -1 | TRUE | FALSE | 1 | Hahn_only | 0.036 | 0.6247 | FALSE | FALSE |
| ZNF786 | 0.260132489 | 0.001370283 | 0.0449061587353084 | 0.950079928254755 | 1 | TRUE | FALSE | 1 | Hahn_only | 0.254 | 0.003876 | TRUE | TRUE |
| ATP6V0E2-AS1 | 0.825898713 | 5.81943E-17 | 0.0498561061240898 | 0.951555841341763 | 1 | TRUE | FALSE | 1 | Hahn_only | 0.304 | 0.04837 | TRUE | TRUE |
| GPD1L | -0.521472562 | 1.96829E-10 | -0.0276207811683254 | 0.951555841341763 | -1 | TRUE | FALSE | 1 | Hahn_only | -0.752 | 0.0003941 | TRUE | TRUE |
| GTF2H5 | 0.262958081 | 0.0000010632 | 0.0291954507514582 | 0.951555841341763 | 1 | TRUE | FALSE | 1 | Hahn_only | 0.352 | 0.001436 | TRUE | TRUE |

| gene | hahn_logFC | hahn_padj | meyer_logFC | meyer_FDR | direction | sig_hahn | sig_meyer | n_sig_bulk | sig_source | sc_logFC_pseudobulk | sc_adjP_pseudobulk | sc_same_direction | sc_sig_adjP_lt0.05 |
|---|---|---|---|---|---|---|---|---|---|---|---|---|---|
| FUT10 | 0.183743815 | 0.018930584 | 0.0327931497914343 | 0.932660632185136 | 1 | TRUE | FALSE | 1 | Hahn_only | 0.134 | 0.1153 | TRUE | FALSE |
| DCTPP1 | 0.1800155 | 0.003585913 | 0.0515779232712123 | 0.948540060306286 | 1 | TRUE | FALSE | 1 | Hahn_only | -0.002 | 0.9953 | FALSE | FALSE |
| ZNF557 | 0.18120598 | 0.009333274 | 0.0272830650978276 | 0.942801798488794 | 1 | TRUE | FALSE | 1 | Hahn_only | -0.019 | 0.8519 | FALSE | FALSE |
| RETSAT | -0.78000455 | 7.03099E-17 | -0.0318915843588326 | 0.95214910594602 | -1 | TRUE | FALSE | 1 | Hahn_only | -1.041 | 0.0000006816 | TRUE | TRUE |
| TRIOBP | -0.192858216 | 0.00027409 | -0.0188267956869753 | 0.95214910594602 | -1 | TRUE | FALSE | 1 | Hahn_only | -0.013 | 0.8373 | TRUE | FALSE |
| KCNIP3 | -0.271401103 | 0.044559321 | -0.123209324949529 | 0.907932940630856 | -1 | TRUE | FALSE | 1 | Hahn_only | -0.276 | 0.0709 | TRUE | FALSE |
| CHST3 | -0.965224008 | 1.10396E-31 | -0.02580048934911 | 0.952503266920252 | -1 | TRUE | FALSE | 1 | Hahn_only | -0.446 | 0.00008928 | TRUE | TRUE |
| TMEM219 | 0.404853757 | 3.0133E-17 | 0.0200630461800754 | 0.952503266920252 | 1 | TRUE | FALSE | 1 | Hahn_only | 0.483 | 0.001269 | TRUE | TRUE |
| TMTC1 | -1.264668802 | 6.44855E-46 | -0.0247079685892055 | 0.952503266920252 | -1 | TRUE | FALSE | 1 | Hahn_only | -0.627 | 0.000006214 | TRUE | TRUE |
| TP53I11 | -0.678106224 | 4.23113E-18 | -0.0290382158775096 | 0.952503266920252 | -1 | TRUE | FALSE | 1 | Hahn_only | 0.45 | 0.001272 | FALSE | TRUE |
| AL691432.2 | 0.549796045 | 1.34054E-10 | 0.0380626915481725 | 0.952503266920252 | 1 | TRUE | FALSE | 1 | Hahn_only | | | | FALSE |
| PHF6 | -0.142523131 | 0.007907756 | -0.022165193978333 | 0.944679563179274 | -1 | TRUE | FALSE | 1 | Hahn_only | 0.056 | 0.498 | FALSE | FALSE |
| CYP20A1 | -0.240655802 | 0.0000252725 | -0.0261324203844862 | 0.952588510467474 | -1 | TRUE | FALSE | 1 | Hahn_only | -0.008 | 0.895 | TRUE | FALSE |
| CEBPD | -2.21060579 | 4.44552E-41 | -0.0595857045011552 | 0.952735346771326 | -1 | TRUE | FALSE | 1 | Hahn_only | -3.42 | 0.000000008103 | TRUE | TRUE |
| ARHGEF2 | 0.485699364 | 1.78724E-32 | 0.0171198434519552 | 0.95274873854057 | 1 | TRUE | FALSE | 1 | Hahn_only | 0.206 | 0.002224 | TRUE | TRUE |
| AC027682.6 | 1.351731995 | 5.25549E-21 | 0.111850428540435 | 0.952757541182668 | 1 | TRUE | FALSE | 1 | Hahn_only | 0.706 | 0.0006739 | TRUE | TRUE |
| KIAA2026 | -0.661403644 | 1.22637E-23 | -0.0122756921172483 | 0.952757541182668 | -1 | TRUE | FALSE | 1 | Hahn_only | 0.026 | 0.6023 | FALSE | FALSE |
| ERG | -0.423560456 | 0.00000000195561 | -0.0206915219137411 | 0.952757541182668 | -1 | TRUE | FALSE | 1 | Hahn_only | 0.513 | 0.02227 | FALSE | TRUE |
| TSSC4 | -0.25090715 | 0.0000131091 | -0.0291024724931238 | 0.952757541182668 | -1 | TRUE | FALSE | 1 | Hahn_only | | | | FALSE |
| BCLAF3 | 0.268517155 | 0.0000153322 | 0.0152145118728896 | 0.952757541182668 | 1 | TRUE | FALSE | 1 | Hahn_only | 0.139 | 0.03377 | TRUE | TRUE |
| FAM3C | -0.248376755 | 0.0000209803 | -0.0199020817018964 | 0.952757541182668 | -1 | TRUE | FALSE | 1 | Hahn_only | -0.074 | 0.5472 | TRUE | FALSE |
| E2F6 | -0.308536706 | 1.99683E-10 | -0.0277926794759364 | 0.952806825098867 | -1 | TRUE | FALSE | 1 | Hahn_only | -0.214 | 0.001041 | TRUE | TRUE |
| ZNF85 | 0.637918666 | 0.00000000136913 | 0.0420200613381271 | 0.952832227401735 | 1 | TRUE | FALSE | 1 | Hahn_only | 0.426 | 0.00003373 | TRUE | TRUE |
| TTC3 | 0.305753825 | 0.000000888001 | 0.0134641601011812 | 0.952832227401735 | 1 | TRUE | FALSE | 1 | Hahn_only | 0.434 | 0.0000009522 | TRUE | TRUE |
| CREB3L4 | 0.646261245 | 1.18519E-14 | 0.0429965418917649 | 0.952915939682765 | 1 | TRUE | FALSE | 1 | Hahn_only | 0.548 | 0.000647 | TRUE | TRUE |
| DHX30 | -0.152484355 | 0.00019807 | -0.0147763177357489 | 0.952757541182668 | -1 | TRUE | FALSE | 1 | Hahn_only | -0.085 | 0.1137 | TRUE | FALSE |
| BCL6 | -0.767076576 | 3.58479E-12 | -0.0338050871128945 | 0.952963515035237 | -1 | TRUE | FALSE | 1 | Hahn_only | -1.206 | 0.00000001758 | TRUE | TRUE |
| EPB41L4B | -0.594742758 | 0.002421521 | -0.0589450803719208 | 0.950567366700276 | -1 | TRUE | FALSE | 1 | Hahn_only | 0.129 | 0.7462 | FALSE | FALSE |
| PTMS | -0.309701538 | 0.000358044 | -0.0320104727903904 | 0.952735346771326 | -1 | TRUE | FALSE | 1 | Hahn_only | -0.255 | 0.166 | TRUE | FALSE |
| BEST1 | -0.550013554 | 0.003054569 | -0.0416855924732667 | 0.950085117293715 | -1 | TRUE | FALSE | 1 | Hahn_only | -0.614 | 0.000008102 | TRUE | TRUE |
| ZNF423 | 0.356735424 | 0.000496214 | 0.0250075152976353 | 0.952757541182668 | 1 | TRUE | FALSE | 1 | Hahn_only | 0.516 | 0.0004589 | TRUE | TRUE |
| RPARP-AS1 | 1.199191881 | 9.44818E-29 | 0.0460098163696005 | 0.953270692368231 | 1 | TRUE | FALSE | 1 | Hahn_only | 0.731 | 0.00003197 | TRUE | TRUE |
| RBMS3 | -0.247712201 | 0.010349115 | -0.0231388698146344 | 0.943042459421202 | -1 | TRUE | FALSE | 1 | Hahn_only | -0.265 | 0.01225 | TRUE | TRUE |
| FUBP3 | 0.207027952 | 0.00000221034 | 0.0137543542205535 | 0.953605547391511 | 1 | TRUE | FALSE | 1 | Hahn_only | 0.028 | 0.5333 | TRUE | FALSE |
| EFL1 | -0.301187766 | 7.53961E-10 | -0.0198331300376854 | 0.953662558136091 | -1 | TRUE | FALSE | 1 | Hahn_only | -0.043 | 0.5645 | TRUE | FALSE |
| ATAD3A | -0.477917141 | 3.17886E-12 | -0.0230489045782529 | 0.95379423781734 | -1 | TRUE | FALSE | 1 | Hahn_only | -0.232 | 0.04987 | TRUE | TRUE |
| FPR3 | -1.019294317 | 0.00000104337 | -0.0703002992602316 | 0.953801436373505 | -1 | TRUE | FALSE | 1 | Hahn_only | -0.479 | 0.09867 | TRUE | FALSE |
| C1orf162 | -0.39049229 | 0.001349392 | -0.0382983777807861 | 0.952503266920252 | -1 | TRUE | FALSE | 1 | Hahn_only | -0.259 | 0.2273 | TRUE | FALSE |
| PABPC1L | 0.698337074 | 0.000599366 | 0.046603715113243 | 0.953587004872369 | 1 | TRUE | FALSE | 1 | Hahn_only | -0.064 | 0.5246 | FALSE | FALSE |
| AL353622.1 | 0.641478962 | 0.035818119 | 0.120488372582049 | 0.918391864022775 | 1 | TRUE | FALSE | 1 | Hahn_only | -0.194 | 0.671 | FALSE | FALSE |
| USP47 | -0.417723639 | 8.57776E-20 | -0.0137795820079639 | 0.95423477113747 | -1 | TRUE | FALSE | 1 | Hahn_only | -0.202 | 0.00004936 | TRUE | TRUE |
| CDIPT | 0.179563749 | 0.0000128383 | 0.0169893725711338 | 0.95423477113747 | 1 | TRUE | FALSE | 1 | Hahn_only | -0.065 | 0.7434 | FALSE | FALSE |
| JMJD8 | -0.168812092 | 0.002378619 | -0.0283251209298273 | 0.951889941702176 | -1 | TRUE | FALSE | 1 | Hahn_only | 0.023 | 0.9649 | FALSE | FALSE |
| TMEM258 | 0.156272435 | 0.024107327 | 0.0508353045633814 | 0.930244031034456 | 1 | TRUE | FALSE | 1 | Hahn_only | -0.571 | 0.01967 | FALSE | TRUE |
| ZNRD1ASP | 0.76965019 | 0.00000000123344 | 0.0241089299440601 | 0.954553906722013 | 1 | TRUE | FALSE | 1 | Hahn_only | | | | FALSE |
| POLG | -0.207734555 | 0.000000317979 | -0.0117619299867909 | 0.954553906722013 | -1 | TRUE | FALSE | 1 | Hahn_only | -0.196 | 0.01753 | TRUE | TRUE |
| ZNF449 | 0.373239058 | 0.000000411731 | 0.0258401031667306 | 0.95462168374325 | 1 | TRUE | FALSE | 1 | Hahn_only | -0.29 | 0.00004246 | FALSE | TRUE |
| ZFP57 | -1.542207655 | 0.035867703 | -0.557854854479959 | 0.918936597617498 | -1 | TRUE | FALSE | 1 | Hahn_only | -1.54 | 0.06528 | TRUE | FALSE |
| EXD2 | -0.135761599 | 0.000796183 | -0.0169536028687739 | 0.954023986309049 | -1 | TRUE | FALSE | 1 | Hahn_only | 0.055 | 0.4602 | FALSE | FALSE |
| CYP26B1 | 0.665639809 | 0.001038394 | 0.0980177234185423 | 0.95379423781734 | 1 | TRUE | FALSE | 1 | Hahn_only | | | | FALSE |
| TMCO1 | -0.091870789 | 0.016395211 | -0.0166880870944737 | 0.938459887019035 | -1 | TRUE | FALSE | 1 | Hahn_only | -0.013 | 0.8052 | TRUE | FALSE |
| APOLD1 | -2.777706223 | 3.35279E-42 | -0.0686973493219575 | 0.954865519041688 | -1 | TRUE | FALSE | 1 | Hahn_only | -0.496 | 0.001367 | TRUE | TRUE |
| FAM50A | -0.441886225 | 1.41513E-13 | -0.0182365155479403 | 0.955048526711632 | -1 | TRUE | FALSE | 1 | Hahn_only | -0.23 | 0.003814 | TRUE | TRUE |
| RNF216 | -0.252845436 | 0.00000236182 | -0.0099821346065068 | 0.95509379243927 | -1 | TRUE | FALSE | 1 | Hahn_only | -0.041 | 0.6247 | TRUE | FALSE |
| SUPT6H | -0.273187994 | 0.00000000670915 | -0.0101143778228589 | 0.955206925589792 | -1 | TRUE | FALSE | 1 | Hahn_only | -0.242 | 0.000242 | TRUE | TRUE |
| AC009113.1 | 0.712930952 | 8.98966E-13 | 0.0460986573017878 | 0.955239746536448 | 1 | TRUE | FALSE | 1 | Hahn_only | 0.326 | 0.2143 | TRUE | FALSE |

| gene | hahn_logFC | hahn_padj | meyer_logFC | meyer_FDR | direction | sig_hahn | sig_meyer | n_sig_bulk | sig_source | sc_logFC_pseudobulk | sc_adjP_pseudobulk | sc_same_direction | sc_sig_adjP_lt0.05 |
|---|---|---|---|---|---|---|---|---|---|---|---|---|---|
| ELMOD3 | 0.323828507 | 0.0000190104 | 0.0269089354673195 | 0.955239746536448 | 1 | TRUE | FALSE | 1 | Hahn_only | -0.175 | 0.07943 | FALSE | FALSE |
| TADA3 | 0.147298953 | 0.000197026 | 0.0169521039044538 | 0.95509379243927 | 1 | TRUE | FALSE | 1 | Hahn_only | 0.002 | 0.9857 | TRUE | FALSE |
| POLR2F | 0.111586893 | 0.044288571 | 0.242606264044336 | 0.911044150822702 | 1 | TRUE | FALSE | 1 | Hahn_only | 0.315 | 0.000168 | TRUE | TRUE |
| AHDC1 | -0.142124661 | 0.035649408 | -0.0326702645336879 | 0.919912207069555 | -1 | TRUE | FALSE | 1 | Hahn_only | -0.038 | 0.6561 | TRUE | FALSE |
| ZMIZ2 | -0.237643447 | 0.0000314932 | -0.0172359520143522 | 0.955666295365531 | -1 | TRUE | FALSE | 1 | Hahn_only | 0.075 | 0.2414 | FALSE | FALSE |
| IFT140 | -0.129292305 | 0.038789225 | -0.0332652337417544 | 0.916912786565205 | -1 | TRUE | FALSE | 1 | Hahn_only | -0.163 | 0.09165 | TRUE | FALSE |
| TMEM70 | -0.291677261 | 0.0000117784 | -0.0223993718568093 | 0.955720602834144 | -1 | TRUE | FALSE | 1 | Hahn_only | -1.333 | 0.0008769 | TRUE | TRUE |
| CHD1L | -0.166516578 | 0.040854329 | -0.0375792398010934 | 0.915019871743706 | -1 | TRUE | FALSE | 1 | Hahn_only | | | | FALSE |
| MCM3AP | -0.48753483 | 4.01106E-33 | -0.0108388127664531 | 0.956003269183405 | -1 | TRUE | FALSE | 1 | Hahn_only | -0.038 | 0.4046 | TRUE | FALSE |
| NCLN | -0.331392026 | 0.0000000134855 | -0.02131252880457 | 0.956003269183405 | -1 | TRUE | FALSE | 1 | Hahn_only | 0.081 | 0.3604 | FALSE | FALSE |
| ATG2B | -0.275038535 | 0.000000306396 | -0.0115997934846104 | 0.956003269183405 | -1 | TRUE | FALSE | 1 | Hahn_only | -0.022 | 0.7298 | TRUE | FALSE |
| C6orf47 | -0.209205777 | 0.000000705852 | -0.0244830828995432 | 0.956003269183405 | -1 | TRUE | FALSE | 1 | Hahn_only | -0.66 | 0.0636 | TRUE | FALSE |
| SDCCAG8 | 0.201271825 | 0.000000735333 | 0.0140761217073104 | 0.956003269183405 | 1 | TRUE | FALSE | 1 | Hahn_only | 0.265 | 0.000006406 | TRUE | TRUE |
| EFCAB14 | -0.190738137 | 0.00000168931 | -0.0114917869313311 | 0.956003269183405 | -1 | TRUE | FALSE | 1 | Hahn_only | 0.047 | 0.6665 | FALSE | FALSE |
| HMCN2 | 0.89349117 | 0.0000494312 | 0.0442170236454306 | 0.956003269183405 | 1 | TRUE | FALSE | 1 | Hahn_only | 0.659 | 0.08083 | TRUE | FALSE |
| PATJ | 0.442296508 | 0.000000118492 | 0.0214375380338298 | 0.956254883413923 | 1 | TRUE | FALSE | 1 | Hahn_only | -0.007 | 0.9719 | FALSE | FALSE |
| LPAR6 | 0.315263748 | 0.003600242 | 0.0306301501617552 | 0.952757541182668 | 1 | TRUE | FALSE | 1 | Hahn_only | 0.177 | 0.1085 | TRUE | FALSE |
| DUSP15 | 1.221467934 | 1.2804E-16 | 0.091971195082809 | 0.956453347065059 | 1 | TRUE | FALSE | 1 | Hahn_only | 1.257 | 0.00001215 | TRUE | TRUE |
| AMD1 | -0.727392865 | 9.76421E-16 | -0.0299203010960546 | 0.956453347065059 | -1 | TRUE | FALSE | 1 | Hahn_only | -0.16 | 0.1418 | TRUE | FALSE |
| AC020904.2 | -0.330693302 | 0.005945107 | -0.0701888896600027 | 0.950716171828652 | -1 | TRUE | FALSE | 1 | Hahn_only | | | | FALSE |
| SLC7A8 | -0.999098505 | 6.90407E-15 | -0.0388124367175861 | 0.956702094328979 | -1 | TRUE | FALSE | 1 | Hahn_only | -1.093 | 0.000001192 | TRUE | TRUE |
| SLC31A2 | -0.505971822 | 0.000000323808 | -0.0350370550682452 | 0.956702094328979 | -1 | TRUE | FALSE | 1 | Hahn_only | -0.616 | 0.00001548 | TRUE | TRUE |
| FBN1 | -0.611452775 | 0.000719692 | -0.0520406258375074 | 0.956003269183405 | -1 | TRUE | FALSE | 1 | Hahn_only | -0.111 | 0.6289 | TRUE | FALSE |
| MAFG | -0.36973069 | 0.00000197509 | -0.0242266772536781 | 0.957067349656942 | -1 | TRUE | FALSE | 1 | Hahn_only | -0.376 | 0.0003648 | TRUE | TRUE |
| MYADM | -0.442001037 | 0.00000418526 | -0.0224436960678582 | 0.957067349656942 | -1 | TRUE | FALSE | 1 | Hahn_only | -0.364 | 0.01808 | TRUE | TRUE |
| NHSL2 | 0.228374864 | 0.049620891 | 0.0453692274677795 | 0.907459739397319 | 1 | TRUE | FALSE | 1 | Hahn_only | 0.996 | 0.00001203 | TRUE | TRUE |
| TRO | 0.85077332 | 8.45571E-10 | 0.0508641232680683 | 0.957090177504231 | 1 | TRUE | FALSE | 1 | Hahn_only | 1.206 | 0.00004059 | TRUE | TRUE |
| TSTD2 | 0.311885591 | 0.00000705307 | 0.0176245112059504 | 0.957173108843344 | 1 | TRUE | FALSE | 1 | Hahn_only | -0.282 | 0.00005041 | FALSE | TRUE |
| ARMCX1 | 0.218867813 | 0.00073571 | 0.0171253358943138 | 0.956453347065059 | 1 | TRUE | FALSE | 1 | Hahn_only | 0.606 | 0.0216 | TRUE | TRUE |
| AC011472.1 | 0.424072981 | 0.000121977 | 0.0513403322147125 | 0.957216605216272 | 1 | TRUE | FALSE | 1 | Hahn_only | 0.263 | 0.005314 | TRUE | TRUE |
| FCGBP | -2.021654698 | 2.73115E-10 | -0.0936017451996272 | 0.957339397044227 | -1 | TRUE | FALSE | 1 | Hahn_only | -0.414 | 0.4664 | TRUE | FALSE |
| LINC00641 | -0.307479648 | 0.0000290854 | -0.0274368748912933 | 0.957339397044227 | -1 | TRUE | FALSE | 1 | Hahn_only | -0.211 | 0.09031 | TRUE | FALSE |
| ADD1 | -0.419877558 | 1.06886E-42 | -0.0102747835994233 | 0.957457660992741 | -1 | TRUE | FALSE | 1 | Hahn_only | -0.111 | 0.1772 | TRUE | FALSE |
| AIDA | -0.326263757 | 4.449E-11 | -0.0172823360207658 | 0.957457660992741 | -1 | TRUE | FALSE | 1 | Hahn_only | 0.205 | 0.02179 | FALSE | TRUE |
| CCAR1 | -0.276561995 | 0.00000000116607 | -0.0102425395317381 | 0.957471543641892 | -1 | TRUE | FALSE | 1 | Hahn_only | -0.156 | 0.00007269 | TRUE | TRUE |
| LINC00893 | 0.611855207 | 0.000303625 | 0.0287199760976076 | 0.957173108843344 | 1 | TRUE | FALSE | 1 | Hahn_only | 0.112 | 0.2745 | TRUE | FALSE |
| MBLAC2 | 0.342918259 | 0.0000484028 | 0.0254448615230933 | 0.957603112535704 | 1 | TRUE | FALSE | 1 | Hahn_only | 0.507 | 0.00002275 | TRUE | TRUE |
| PPP1R18 | -0.215426247 | 0.024080897 | -0.0456383906304549 | 0.93361307902194 | -1 | TRUE | FALSE | 1 | Hahn_only | -0.186 | 0.2123 | TRUE | FALSE |
| RPL35A | 0.322413916 | 1.18399E-10 | 0.0175629778370388 | 0.957718711816287 | 1 | TRUE | FALSE | 1 | Hahn_only | | | | FALSE |
| FAM91A1 | -0.547556668 | 7.84969E-26 | -0.0202909367398136 | 0.957719355119462 | -1 | TRUE | FALSE | 1 | Hahn_only | -0.243 | 0.00005731 | TRUE | TRUE |
| GNL3 | -0.415506111 | 1.03235E-22 | -0.0189488126372351 | 0.957719355119462 | -1 | TRUE | FALSE | 1 | Hahn_only | -0.287 | 0.00001227 | TRUE | TRUE |
| TRIL | 1.997516495 | 1.25848E-27 | 0.0431763793829114 | 0.957719355119462 | 1 | TRUE | FALSE | 1 | Hahn_only | 2.222 | 0.00000102 | TRUE | TRUE |
| MCTP1 | -0.924227614 | 2.24588E-11 | -0.0361080488984113 | 0.957719355119462 | -1 | TRUE | FALSE | 1 | Hahn_only | -0.072 | 0.7228 | TRUE | FALSE |
| LINC00844 | -1.473158367 | 7.35289E-11 | -0.120644656586358 | 0.957719355119462 | -1 | TRUE | FALSE | 1 | Hahn_only | -1.061 | 0.005636 | TRUE | TRUE |
| LINC00881 | -0.700212918 | 0.0000591902 | -0.0641554972526505 | 0.957719355119462 | -1 | TRUE | FALSE | 1 | Hahn_only | -1.344 | 0.0007541 | TRUE | TRUE |
| SNX9 | -0.207568313 | 0.000000759978 | -0.0114145840825818 | 0.95788771515332 | -1 | TRUE | FALSE | 1 | Hahn_only | -0.137 | 0.1104 | TRUE | FALSE |
| AP4B1 | 0.484163014 | 3.00516E-20 | 0.0201087778233569 | 0.958091839114431 | 1 | TRUE | FALSE | 1 | Hahn_only | 0.449 | 0.000008705 | TRUE | TRUE |
| SCML1 | -0.188193731 | 0.015212829 | -0.0313090692286938 | 0.942940344353221 | -1 | TRUE | FALSE | 1 | Hahn_only | -0.523 | 0.00000006773 | TRUE | TRUE |
| SNX8 | -0.276083382 | 0.000468871 | -0.0263954755510968 | 0.957719355119462 | -1 | TRUE | FALSE | 1 | Hahn_only | -0.076 | 0.2889 | TRUE | FALSE |
| SCP2 | 0.105693937 | 0.017743787 | 0.0152969105283425 | 0.940494106268374 | 1 | TRUE | FALSE | 1 | Hahn_only | 0.259 | 0.0001277 | TRUE | TRUE |
| IK | -0.112717033 | 0.006905071 | -0.0154943898770551 | 0.951555841341763 | -1 | TRUE | FALSE | 1 | Hahn_only | -0.041 | 0.6734 | TRUE | FALSE |
| FGF14 | 0.833776656 | 2.6106E-14 | 0.0331655012221633 | 0.958520661870857 | 1 | TRUE | FALSE | 1 | Hahn_only | 1.244 | 0.00000001155 | TRUE | TRUE |
| TMEM44-AS1 | 0.76724519 | 0.000000220535 | 0.0483286534734727 | 0.958520661870857 | 1 | TRUE | FALSE | 1 | Hahn_only | 0.319 | 0.007641 | TRUE | TRUE |
| PPIA | -0.173459256 | 0.001011791 | -0.0180317117638954 | 0.957565423585655 | -1 | TRUE | FALSE | 1 | Hahn_only | -0.548 | 0.003198 | TRUE | TRUE |
| SLC25A16 | 0.287574853 | 0.000000205957 | 0.0158439538348682 | 0.958609661740254 | 1 | TRUE | FALSE | 1 | Hahn_only | -0.248 | 0.0007511 | FALSE | TRUE |
| RNASEH1-AS1 | 0.423297997 | 0.002706201 | 0.0499999052431807 | 0.955930738705504 | 1 | TRUE | FALSE | 1 | Hahn_only | 0.656 | 0.0001078 | TRUE | TRUE |

| gene | hahn_logFC | hahn_padj | meyer_logFC | meyer_FDR | direction | sig_hahn | sig_meyer | n_sig_bulk | sig_source | sc_logFC_pseudobulk | sc_adjP_pseudobulk | sc_same_direction | sc_sig_adjP_lt0.05 |
|---|---|---|---|---|---|---|---|---|---|---|---|---|---|
| SHKBP1 | -0.240989651 | 0.010060884 | -0.0338878267713871 | 0.948636267981016 | -1 | TRUE | FALSE | 1 | Hahn_only | 0.066 | 0.6693 | FALSE | FALSE |
| TENM3 | 0.282910533 | 0.048198085 | 0.0482161362223589 | 0.910579428243444 | 1 | TRUE | FALSE | 1 | Hahn_only | 0.935 | 0.001759 | TRUE | TRUE |
| SSRP1 | -0.332799491 | 4.09813E-15 | -0.0130865530695223 | 0.958824227051708 | -1 | TRUE | FALSE | 1 | Hahn_only | -0.263 | 0.05002 | TRUE | FALSE |
| FAM43A | 0.579454786 | 0.00000223435 | 0.0300272010588682 | 0.959508446649959 | 1 | TRUE | FALSE | 1 | Hahn_only | 0.734 | 0.00249 | TRUE | TRUE |
| TAF8 | -0.264555843 | 0.0000000371159 | -0.0140877359479411 | 0.959657114818904 | -1 | TRUE | FALSE | 1 | Hahn_only | -0.275 | 0.00002164 | TRUE | TRUE |
| MTHFSD | 0.41022847 | 5.20833E-21 | 0.0227222868489619 | 0.959714621899659 | 1 | TRUE | FALSE | 1 | Hahn_only | 0.288 | 0.00009564 | TRUE | TRUE |
| SNX17 | -0.244879107 | 0.00000000209894 | -0.0161293747364261 | 0.959714621899659 | -1 | TRUE | FALSE | 1 | Hahn_only | -0.698 | 0.003145 | TRUE | TRUE |
| UQCRQ | 0.320957905 | 0.00000736205 | 0.0160402114948304 | 0.959714621899659 | 1 | TRUE | FALSE | 1 | Hahn_only | | | | FALSE |
| ATP9A | -0.220378404 | 0.008635604 | -0.0194121652370044 | 0.951322980363686 | -1 | TRUE | FALSE | 1 | Hahn_only | 0.051 | 0.625 | FALSE | FALSE |
| AKR1C3 | -0.748722091 | 5.02029E-12 | -0.0379603460274672 | 0.959987955075229 | -1 | TRUE | FALSE | 1 | Hahn_only | -0.289 | 0.1753 | TRUE | FALSE |
| DNAH10OS | -0.761719534 | 0.00000026951 | -0.0398189315994216 | 0.959987955075229 | -1 | TRUE | FALSE | 1 | Hahn_only | | | | FALSE |
| TBX5 | 0.417384196 | 0.0000650113 | 0.0193072622734584 | 0.959987955075229 | 1 | TRUE | FALSE | 1 | Hahn_only | 0.605 | 0.004752 | TRUE | TRUE |
| CHERP | 0.132661597 | 0.004072188 | 0.0171126526725124 | 0.956003269183405 | 1 | TRUE | FALSE | 1 | Hahn_only | 0.031 | 0.6302 | TRUE | FALSE |
| BNIP3 | -0.179129801 | 0.004658731 | -0.0177713453678629 | 0.955579357304957 | -1 | TRUE | FALSE | 1 | Hahn_only | -0.652 | 0.00004556 | TRUE | TRUE |
| SLC10A7 | -0.185873659 | 0.015224169 | -0.035671958386087 | 0.945348871825191 | -1 | TRUE | FALSE | 1 | Hahn_only | 0.068 | 0.3566 | FALSE | FALSE |
| RPL32P3 | 0.306173851 | 0.007864716 | 0.0218858288684077 | 0.952757541182668 | 1 | TRUE | FALSE | 1 | Hahn_only | | | | FALSE |
| PIGV | 0.196415016 | 0.002962898 | 0.0414005474632318 | 0.957673001616176 | 1 | TRUE | FALSE | 1 | Hahn_only | 0.015 | 0.9281 | TRUE | FALSE |
| GCSHP5 | 0.404790355 | 0.00122568 | 0.0594742060824691 | 0.959714621899659 | 1 | TRUE | FALSE | 1 | Hahn_only | | | | FALSE |
| GPAM | 0.219002353 | 0.011439368 | 0.0275762520191704 | 0.949720647784808 | 1 | TRUE | FALSE | 1 | Hahn_only | -0.751 | 0.1207 | FALSE | FALSE |
| CLIP4 | -0.199039482 | 0.005254967 | -0.0177771337866023 | 0.956003269183405 | -1 | TRUE | FALSE | 1 | Hahn_only | -0.497 | 0.00005185 | TRUE | TRUE |
| MBD2 | -0.451071539 | 8.44513E-29 | -0.0133820601543071 | 0.961299922234807 | -1 | TRUE | FALSE | 1 | Hahn_only | -0.227 | 0.001271 | TRUE | TRUE |
| SYTL2 | 0.932592221 | 3.62196E-14 | 0.02868481872109 | 0.961299922234807 | 1 | TRUE | FALSE | 1 | Hahn_only | 1.445 | 0.0000001545 | TRUE | TRUE |
| OPTN | -0.328622493 | 7.68121E-11 | -0.014796383214292 | 0.961299922234807 | -1 | TRUE | FALSE | 1 | Hahn_only | -0.052 | 0.5046 | TRUE | FALSE |
| G0S2 | 1.185726811 | 5.80269E-10 | 0.0427627184721789 | 0.961299922234807 | 1 | TRUE | FALSE | 1 | Hahn_only | 0.867 | 0.1715 | TRUE | FALSE |
| RAD50 | -0.486204698 | 0.00000650882 | -0.0254429642129892 | 0.961299922234807 | -1 | TRUE | FALSE | 1 | Hahn_only | -0.078 | 0.1205 | TRUE | FALSE |
| SRP54 | -0.137565743 | 0.0000301463 | -0.0116463343230098 | 0.961299922234807 | -1 | TRUE | FALSE | 1 | Hahn_only | -0.023 | 0.6671 | TRUE | FALSE |
| ATP6AP2 | -0.098953391 | 0.04155563 | -0.0287980902654686 | 0.919912207069555 | -1 | TRUE | FALSE | 1 | Hahn_only | -0.451 | 0.004347 | TRUE | TRUE |
| CLPTM1 | -0.307095109 | 1.92878E-11 | -0.0137673868487666 | 0.961477427359619 | -1 | TRUE | FALSE | 1 | Hahn_only | -0.072 | 0.2407 | TRUE | FALSE |
| HIBCH | 0.417910338 | 0.0000000441417 | 0.0207604677130122 | 0.961477427359619 | 1 | TRUE | FALSE | 1 | Hahn_only | 0.611 | 0.0000005711 | TRUE | TRUE |
| PDCL | -0.116319291 | 0.029035556 | -0.0304866579729506 | 0.932454702324122 | -1 | TRUE | FALSE | 1 | Hahn_only | 0.203 | 0.1419 | FALSE | FALSE |
| STARD8 | -0.216598575 | 0.003261978 | -0.0230848224629454 | 0.958520661870857 | -1 | TRUE | FALSE | 1 | Hahn_only | 0.422 | 0.009089 | FALSE | TRUE |
| BBOF1 | 0.240329039 | 0.004296051 | 0.034089996235988 | 0.957719355119462 | 1 | TRUE | FALSE | 1 | Hahn_only | 0.282 | 0.005016 | TRUE | TRUE |
| AGRN | 0.796460118 | 8.34895E-16 | 0.0305711213630451 | 0.962158995075506 | 1 | TRUE | FALSE | 1 | Hahn_only | 0.895 | 0.0001173 | TRUE | TRUE |
| ITGB6 | 1.453721378 | 0.0000010116 | 0.0541537891778017 | 0.962158995075506 | 1 | TRUE | FALSE | 1 | Hahn_only | | | | FALSE |
| PCM1 | -0.42119144 | 1.91095E-11 | -0.0137857306830722 | 0.962580851344514 | -1 | TRUE | FALSE | 1 | Hahn_only | 0.215 | 0.0000246 | FALSE | TRUE |
| UTRN | -0.459432146 | 0.00000000445143 | -0.0097134036846962 | 0.962580851344514 | -1 | TRUE | FALSE | 1 | Hahn_only | 0.187 | 0.07383 | FALSE | FALSE |
| UBL7 | 0.207827267 | 0.00000650808 | 0.0177068379463225 | 0.962580851344514 | 1 | TRUE | FALSE | 1 | Hahn_only | 0.044 | 0.7473 | TRUE | FALSE |
| NUDT14 | 0.658426374 | 6.80072E-10 | 0.0344381534170786 | 0.962693211546206 | 1 | TRUE | FALSE | 1 | Hahn_only | 0.395 | 0.1378 | TRUE | FALSE |
| HPS4 | 0.393913656 | 0.0000000858133 | 0.0155860083104377 | 0.962693211546206 | 1 | TRUE | FALSE | 1 | Hahn_only | 0.204 | 0.003774 | TRUE | TRUE |
| MBTD1 | 0.166560623 | 0.006690825 | 0.016538561652707 | 0.956003269183405 | 1 | TRUE | FALSE | 1 | Hahn_only | 0.163 | 0.003333 | TRUE | TRUE |
| HMGB2 | 0.360060757 | 0.000000264402 | 0.017456788478987 | 0.962791365185762 | 1 | TRUE | FALSE | 1 | Hahn_only | -0.959 | 0.0002687 | FALSE | TRUE |
| SPRED2 | -0.153326986 | 0.031514316 | -0.0361217883757379 | 0.931309352600309 | -1 | TRUE | FALSE | 1 | Hahn_only | 0.084 | 0.4566 | FALSE | FALSE |
| TADA2B | -0.399053865 | 9.78705E-23 | -0.0137584362822278 | 0.963076468161989 | -1 | TRUE | FALSE | 1 | Hahn_only | -0.213 | 0.1427 | TRUE | FALSE |
| ALG11 | -0.294020981 | 0.000501395 | -0.019562810084725 | 0.9626368652922 | -1 | TRUE | FALSE | 1 | Hahn_only | 0.118 | 0.06359 | FALSE | FALSE |
| FAM161B | 0.721425514 | 2.2999E-26 | 0.0224840399039995 | 0.963274454478972 | 1 | TRUE | FALSE | 1 | Hahn_only | 0.583 | 0.00003248 | TRUE | TRUE |
| TESK1 | -0.200650087 | 0.000619874 | -0.0206716122178477 | 0.962693211546206 | -1 | TRUE | FALSE | 1 | Hahn_only | -0.212 | 0.1513 | TRUE | FALSE |
| C2orf42 | 0.177126718 | 0.010674174 | 0.0309046292005895 | 0.952757541182668 | 1 | TRUE | FALSE | 1 | Hahn_only | 0.156 | 0.008156 | TRUE | TRUE |
| ARL16 | 0.258358548 | 0.003732083 | 0.0290353196378212 | 0.959714621899659 | 1 | TRUE | FALSE | 1 | Hahn_only | -0.141 | 0.1937 | FALSE | FALSE |
| PIP5K1B | -0.206035165 | 0.005581668 | -0.017709125712076 | 0.95795923932983 | -1 | TRUE | FALSE | 1 | Hahn_only | 0.062 | 0.7414 | FALSE | FALSE |
| PIGW | -0.480503749 | 0.00000000269044 | -0.0347690119713045 | 0.963926874430921 | -1 | TRUE | FALSE | 1 | Hahn_only | -0.41 | 0.09554 | TRUE | FALSE |
| KIF5C | -0.66558137 | 0.0000570372 | -0.048749836275931 | 0.963977322706126 | -1 | TRUE | FALSE | 1 | Hahn_only | -0.372 | 0.04047 | TRUE | TRUE |
| CMTM4 | -0.594119801 | 1.02418E-20 | -0.0277070776357359 | 0.964086418646544 | -1 | TRUE | FALSE | 1 | Hahn_only | -0.148 | 0.05887 | TRUE | FALSE |
| SARM1 | 0.459321316 | 1.45386E-13 | 0.019352234064498 | 0.964337857279173 | 1 | TRUE | FALSE | 1 | Hahn_only | 0.216 | 0.001747 | TRUE | TRUE |
| PKD1 | -0.236592933 | 0.000558535 | -0.020149109284429 | 0.963916773438411 | -1 | TRUE | FALSE | 1 | Hahn_only | -0.047 | 0.4748 | TRUE | FALSE |
| IQGAP1 | -0.315515728 | 0.000109807 | -0.0157282238974644 | 0.964538966811429 | -1 | TRUE | FALSE | 1 | Hahn_only | 0.038 | 0.6856 | FALSE | FALSE |
| NHSL1 | 0.389118738 | 0.000000302582 | 0.0105284393969928 | 0.964658393816508 | 1 | TRUE | FALSE | 1 | Hahn_only | 0.226 | 0.02555 | TRUE | TRUE |

| gene | hahn_logFC | hahn_padj | meyer_logFC | meyer_FDR | direction | sig_hahn | sig_meyer | n_sig_bulk | sig_source | sc_logFC_pseudobulk | sc_adjP_pseudobulk | sc_same_direction | sc_sig_adjP_lt0.05 |
|---|---|---|---|---|---|---|---|---|---|---|---|---|---|
| ZNF184 | 0.214264674 | 0.0000928182 | 0.0222777107327156 | 0.964658393816508 | 1 | TRUE | FALSE | 1 | Hahn_only | 0.136 | 0.3874 | TRUE | FALSE |
| FAM234A | 0.154303471 | 0.00812812 | 0.023211607713813 | 0.956729491057307 | 1 | TRUE | FALSE | 1 | Hahn_only | 0.225 | 0.0006605 | TRUE | TRUE |
| ZNF540 | 0.58658044 | 5.56598E-10 | 0.028261663204816 | 0.964877650695885 | 1 | TRUE | FALSE | 1 | Hahn_only | 0.05 | 0.6294 | TRUE | FALSE |
| PARL | 0.277234521 | 0.003629858 | 0.0575923320065368 | 0.961637156705558 | 1 | TRUE | FALSE | 1 | Hahn_only | -0.124 | 0.002564 | FALSE | TRUE |
| USP16 | -0.354239552 | 4.74642E-22 | -0.0116435507703918 | 0.965286012311446 | -1 | TRUE | FALSE | 1 | Hahn_only | -0.04 | 0.4025 | TRUE | FALSE |
| PHKA2 | -0.456798876 | 2.27591E-16 | -0.0166132136593654 | 0.965286012311446 | -1 | TRUE | FALSE | 1 | Hahn_only | -0.334 | 0.01017 | TRUE | TRUE |
| MT-ND6 | -0.561974864 | 0.000253524 | -0.0249802324119561 | 0.965039642001577 | -1 | TRUE | FALSE | 1 | Hahn_only | | | | FALSE |
| SMG7 | -0.149512509 | 0.002445682 | -0.0123176196093922 | 0.962904961345935 | -1 | TRUE | FALSE | 1 | Hahn_only | 0.048 | 0.3823 | FALSE | FALSE |
| RBM45 | 0.241316122 | 0.0000475568 | 0.0230410905957347 | 0.965362815426778 | 1 | TRUE | FALSE | 1 | Hahn_only | 0.207 | 0.0008432 | TRUE | TRUE |
| DIRAS1 | -0.38653224 | 0.0000641286 | -0.0182347124230741 | 0.965362815426778 | -1 | TRUE | FALSE | 1 | Hahn_only | -0.39 | 0.05943 | TRUE | FALSE |
| KCND3 | -0.710475826 | 1.2558E-17 | -0.0171816712860317 | 0.965789202275161 | -1 | TRUE | FALSE | 1 | Hahn_only | -0.333 | 0.08132 | TRUE | FALSE |
| SLC11A2 | -0.414930443 | 9.74608E-17 | -0.0112607537302977 | 0.965789202275161 | -1 | TRUE | FALSE | 1 | Hahn_only | -0.312 | 0.0000008727 | TRUE | TRUE |
| KIT | 1.271049157 | 7.73683E-14 | 0.0460654232243033 | 0.965789202275161 | 1 | TRUE | FALSE | 1 | Hahn_only | 1.554 | 0.00009191 | TRUE | TRUE |
| OSBPL8 | -0.561059066 | 3.91188E-11 | -0.0132012244500673 | 0.965789202275161 | -1 | TRUE | FALSE | 1 | Hahn_only | -0.415 | 0.0000006899 | TRUE | TRUE |
| MKLN1-AS | -0.464563488 | 0.00000000212526 | -0.0491104576326475 | 0.965789202275161 | -1 | TRUE | FALSE | 1 | Hahn_only | -0.453 | 0.00008947 | TRUE | TRUE |
| DPM3 | 0.476564756 | 0.00000000333619 | 0.0319790415573316 | 0.965789202275161 | 1 | TRUE | FALSE | 1 | Hahn_only | | | | FALSE |
| BIN3 | -0.350784831 | 0.00000002714 | -0.0192515961686552 | 0.965789202275161 | -1 | TRUE | FALSE | 1 | Hahn_only | -0.399 | 0.00003653 | TRUE | TRUE |
| STX17 | -0.250045759 | 0.0000002093 | -0.0142214822102647 | 0.965789202275161 | -1 | TRUE | FALSE | 1 | Hahn_only | 0.117 | 0.03051 | FALSE | TRUE |
| HPCAL1 | -0.318433871 | 0.000000525831 | -0.017180693779052 | 0.965789202275161 | -1 | TRUE | FALSE | 1 | Hahn_only | -0.062 | 0.6112 | TRUE | FALSE |
| TMEM218 | 0.303080173 | 0.00000252459 | 0.0317022508271187 | 0.965789202275161 | 1 | TRUE | FALSE | 1 | Hahn_only | 0.298 | 0.05288 | TRUE | FALSE |
| KAZALD1 | 0.607650932 | 0.0000105407 | 0.0361085696965981 | 0.965789202275161 | 1 | TRUE | FALSE | 1 | Hahn_only | | | | FALSE |
| PTRHD1 | 0.285500272 | 0.000070951 | 0.0246113264653321 | 0.965789202275161 | 1 | TRUE | FALSE | 1 | Hahn_only | | | | FALSE |
| PRKRIP1 | 0.339753083 | 0.000000324954 | 0.01449394443491 | 0.965884098080317 | 1 | TRUE | FALSE | 1 | Hahn_only | -0.076 | 0.08688 | FALSE | FALSE |
| MBD4 | -0.133137446 | 0.000295423 | -0.0112756895785036 | 0.965789202275161 | -1 | TRUE | FALSE | 1 | Hahn_only | -0.292 | 0.001661 | TRUE | TRUE |
| CCT7 | -0.249014041 | 2.83102E-10 | -0.0100915728916486 | 0.966163941983689 | -1 | TRUE | FALSE | 1 | Hahn_only | -0.314 | 0.01763 | TRUE | TRUE |
| PLEKHO1 | -1.11625833 | 2.44552E-18 | -0.0307197303163407 | 0.966376353080948 | -1 | TRUE | FALSE | 1 | Hahn_only | -0.256 | 0.07896 | TRUE | FALSE |
| RPL7L1 | -0.246494011 | 1.44732E-12 | -0.0112861427544328 | 0.966376353080948 | -1 | TRUE | FALSE | 1 | Hahn_only | | | | FALSE |
| AL353763.2 | 0.881320466 | 0.00000002714 | 0.0436471773473137 | 0.966376353080948 | 1 | TRUE | FALSE | 1 | Hahn_only | | | | FALSE |
| INO80 | -0.257692276 | 0.00000000338116 | -0.0104712288375513 | 0.966384699246513 | -1 | TRUE | FALSE | 1 | Hahn_only | -0.157 | 0.0007173 | TRUE | TRUE |
| SEMA6C | 0.390662159 | 0.0000139923 | 0.0240789120552338 | 0.966384699246513 | 1 | TRUE | FALSE | 1 | Hahn_only | 0.487 | 0.0002203 | TRUE | TRUE |
| PIP4K2B | 0.142165031 | 0.0000712416 | 0.0096691958922543 | 0.966341248598144 | 1 | TRUE | FALSE | 1 | Hahn_only | 0.34 | 0.0000004122 | TRUE | TRUE |
| AC020915.3 | 0.237954986 | 0.000670646 | 0.0547285083837464 | 0.965789202275161 | 1 | TRUE | FALSE | 1 | Hahn_only | | | | FALSE |
| NFKBIA | -0.954435461 | 9.73373E-28 | -0.0246506863427828 | 0.96657208498732 | -1 | TRUE | FALSE | 1 | Hahn_only | -1.105 | 0.00000057 | TRUE | TRUE |
| SRBD1 | 0.182475606 | 0.000829628 | 0.0160014421773987 | 0.965789202275161 | 1 | TRUE | FALSE | 1 | Hahn_only | 0.107 | 0.03669 | TRUE | TRUE |
| LARP1B | -0.670615872 | 1.78235E-36 | -0.0143081976555682 | 0.966661182188576 | -1 | TRUE | FALSE | 1 | Hahn_only | -0.193 | 0.01318 | TRUE | TRUE |
| RSBN1L | -0.158440403 | 0.001910475 | -0.0148487327976448 | 0.964877650695885 | -1 | TRUE | FALSE | 1 | Hahn_only | -0.219 | 0.0001486 | TRUE | TRUE |
| LGMN | 0.154364943 | 0.026056354 | 0.0261902610922301 | 0.94082070339549 | 1 | TRUE | FALSE | 1 | Hahn_only | 0.509 | 0.001328 | TRUE | TRUE |
| DIRAS3 | 1.562031021 | 1.46279E-10 | 0.0739514314947931 | 0.967051770627403 | 1 | TRUE | FALSE | 1 | Hahn_only | 0.172 | 0.5469 | TRUE | FALSE |
| AC091271.1 | 0.916609611 | 2.68073E-14 | 0.0455265717312047 | 0.96706680578844 | 1 | TRUE | FALSE | 1 | Hahn_only | | | | FALSE |
| CCDC85C | -0.280295079 | 0.000316996 | -0.017444768926077 | 0.96679745964429 | -1 | TRUE | FALSE | 1 | Hahn_only | 0.043 | 0.6381 | FALSE | FALSE |
| AC015813.1 | 0.628265239 | 0.00054211 | 0.0162540615870395 | 0.966581016001286 | 1 | TRUE | FALSE | 1 | Hahn_only | -0.111 | 0.4109 | FALSE | FALSE |
| SH3BP5-AS1 | 0.445595574 | 0.014354655 | 0.0180382665352358 | 0.952832227401735 | 1 | TRUE | FALSE | 1 | Hahn_only | -0.029 | 0.806 | FALSE | FALSE |
| MIR193BHG | 0.462293871 | 0.0000114213 | 0.0438640279450152 | 0.967300809667075 | 1 | TRUE | FALSE | 1 | Hahn_only | -0.793 | 0.00002019 | FALSE | TRUE |
| RNF31 | -0.392570338 | 6.8139E-13 | -0.0169449743273715 | 0.967413381166579 | -1 | TRUE | FALSE | 1 | Hahn_only | -0.176 | 0.007694 | TRUE | TRUE |
| MS4A4A | -1.968263577 | 6.55231E-23 | -0.0427722046272311 | 0.967480400848812 | -1 | TRUE | FALSE | 1 | Hahn_only | -0.733 | 0.004453 | TRUE | TRUE |
| AC000123.3 | -0.791656014 | 4.52107E-10 | -0.0226690728542529 | 0.967480400848812 | -1 | TRUE | FALSE | 1 | Hahn_only | | | | FALSE |
| UBA5 | -0.174421593 | 0.00000733194 | -0.0110279180086038 | 0.967480400848812 | -1 | TRUE | FALSE | 1 | Hahn_only | 0.019 | 0.773 | FALSE | FALSE |
| RALGPS1 | 0.325876151 | 0.000000185859 | 0.0150533880470044 | 0.967748098543412 | 1 | TRUE | FALSE | 1 | Hahn_only | 0.106 | 0.2812 | TRUE | FALSE |
| IFT80 | 0.188385437 | 0.027895325 | 0.039836383033111 | 0.93988184117834 | 1 | TRUE | FALSE | 1 | Hahn_only | 0.171 | 0.01227 | TRUE | TRUE |
| MBD1 | -0.105026056 | 0.014521327 | -0.0136278735157138 | 0.953270692368231 | -1 | TRUE | FALSE | 1 | Hahn_only | -0.144 | 0.008767 | TRUE | TRUE |
| SHROOM4 | -0.284150105 | 0.001450926 | -0.018677767967535 | 0.966384699246513 | -1 | TRUE | FALSE | 1 | Hahn_only | 0.565 | 0.000562 | FALSE | TRUE |
| KANK2 | -0.4378758 | 6.79762E-10 | -0.0121775056008119 | 0.967876942766816 | -1 | TRUE | FALSE | 1 | Hahn_only | -0.265 | 0.0017 | TRUE | TRUE |
| TTYH2 | 0.373137294 | 0.000011973 | 0.0218856175397126 | 0.967876942766816 | 1 | TRUE | FALSE | 1 | Hahn_only | 0.439 | 0.007933 | TRUE | TRUE |
| ADCY7 | 0.375811649 | 0.038258132 | 0.0512833673143067 | 0.929649810777006 | 1 | TRUE | FALSE | 1 | Hahn_only | 0.239 | 0.2237 | TRUE | FALSE |
| THADA | -0.433359807 | 8.79517E-20 | -0.0093209882577493 | 0.967927126446078 | -1 | TRUE | FALSE | 1 | Hahn_only | -0.003 | 0.9564 | TRUE | FALSE |
| MTAP | 0.301397189 | 8.23447E-10 | 0.0143701649929186 | 0.967927126446078 | 1 | TRUE | FALSE | 1 | Hahn_only | 0.04 | 0.4031 | TRUE | FALSE |

| gene | hahn_logFC | hahn_padj | meyer_logFC | meyer_FDR | direction | sig_hahn | sig_meyer | n_sig_bulk | sig_source | sc_logFC_pseudobulk | sc_adjP_pseudobulk | sc_same_direction | sc_sig_adjP_lt0.05 |
|---|---|---|---|---|---|---|---|---|---|---|---|---|---|
| ZC3H14 | -0.242069243 | 0.00000000123168 | -0.0100754187917295 | 0.967927126446078 | -1 | TRUE | FALSE | 1 | Hahn_only | -0.05 | 0.3761 | TRUE | FALSE |
| MT-CO3 | 0.411114614 | 0.0000000930376 | 0.0216021829703669 | 0.967927126446078 | 1 | TRUE | FALSE | 1 | Hahn_only | | | | FALSE |
| SLC25A19 | -0.332753737 | 0.000653437 | -0.0271703198921361 | 0.967300809667075 | -1 | TRUE | FALSE | 1 | Hahn_only | -0.205 | 0.128 | TRUE | FALSE |
| MYCBP2 | -0.38205778 | 0.000000836754 | -0.0066555348496624 | 0.968005668948037 | -1 | TRUE | FALSE | 1 | Hahn_only | 0.012 | 0.9059 | FALSE | FALSE |
| RAB2B | 0.200610617 | 0.000001323 | 0.0197648503036791 | 0.968005668948037 | 1 | TRUE | FALSE | 1 | Hahn_only | -0.147 | 0.03489 | FALSE | TRUE |
| PRDM4 | -0.379426515 | 1.33694E-17 | -0.0119767143062018 | 0.968181629842907 | -1 | TRUE | FALSE | 1 | Hahn_only | 0.055 | 0.4504 | FALSE | FALSE |
| ACOX1 | -0.191744261 | 0.001231595 | -0.009236679463326 | 0.967051770627403 | -1 | TRUE | FALSE | 1 | Hahn_only | -0.25 | 0.002704 | TRUE | TRUE |
| OSBP2 | 0.673430801 | 0.00000316514 | 0.0256714088548723 | 0.968312284539535 | 1 | TRUE | FALSE | 1 | Hahn_only | 0.14 | 0.2399 | TRUE | FALSE |
| POLR1C | -0.155324018 | 0.003052018 | -0.025938983922988 | 0.965273402599777 | -1 | TRUE | FALSE | 1 | Hahn_only | -0.096 | 0.1819 | TRUE | FALSE |
| SNX29 | -0.249986898 | 0.0000282901 | -0.010812285509198 | 0.968312284539535 | -1 | TRUE | FALSE | 1 | Hahn_only | -0.2 | 0.000971 | TRUE | TRUE |
| CEP76 | -0.237196551 | 0.000309997 | -0.0252287230364863 | 0.968312284539535 | -1 | TRUE | FALSE | 1 | Hahn_only | 0.403 | 0.000004185 | FALSE | TRUE |
| NOMO2 | -0.299938046 | 0.002475294 | -0.0199650103715962 | 0.966163941983689 | -1 | TRUE | FALSE | 1 | Hahn_only | 0.216 | 0.09918 | FALSE | FALSE |
| UBE2L3 | -0.151492729 | 0.000134802 | -0.0104315906079266 | 0.968538943214581 | -1 | TRUE | FALSE | 1 | Hahn_only | -0.084 | 0.06862 | TRUE | FALSE |
| ANGEL2 | 0.177131375 | 0.000446507 | 0.0111484704207274 | 0.968244906250624 | 1 | TRUE | FALSE | 1 | Hahn_only | 0.024 | 0.7084 | TRUE | FALSE |
| CCDC102A | 0.299773266 | 0.000180391 | 0.0248209748826607 | 0.968520462901984 | 1 | TRUE | FALSE | 1 | Hahn_only | 0.396 | 0.002216 | TRUE | TRUE |
| DOCK10 | 0.584290488 | 0.000138941 | 0.0295378986910066 | 0.968677823767698 | 1 | TRUE | FALSE | 1 | Hahn_only | 0.847 | 0.0000137 | TRUE | TRUE |
| MOB3C | 0.193829345 | 0.003583772 | 0.0199960148035864 | 0.965286012311446 | 1 | TRUE | FALSE | 1 | Hahn_only | | | | FALSE |
| PCDH17 | 0.388993476 | 0.017332761 | 0.0526635179273682 | 0.951555841341763 | 1 | TRUE | FALSE | 1 | Hahn_only | 0.839 | 0.0003048 | TRUE | TRUE |
| STK36 | 0.314700011 | 0.000599493 | 0.0177387842001911 | 0.968312284539535 | 1 | TRUE | FALSE | 1 | Hahn_only | 0.211 | 0.02245 | TRUE | TRUE |
| BOD1 | 0.328714161 | 7.70453E-13 | 0.0143760345764762 | 0.969088025020971 | 1 | TRUE | FALSE | 1 | Hahn_only | 0.055 | 0.6629 | TRUE | FALSE |
| ZNF44 | 0.149309488 | 0.022474945 | 0.021807791046909 | 0.94673575509705 | 1 | TRUE | FALSE | 1 | Hahn_only | 0.078 | 0.3177 | TRUE | FALSE |
| SCAMP3 | -0.109338384 | 0.01858662 | -0.0236988463959342 | 0.950716171828652 | -1 | TRUE | FALSE | 1 | Hahn_only | 0.039 | 0.6223 | FALSE | FALSE |
| MFSD4B | -0.301695675 | 0.000041005 | -0.0206691795098403 | 0.969357862651499 | -1 | TRUE | FALSE | 1 | Hahn_only | -0.347 | 0.00001154 | TRUE | TRUE |
| SLC25A34 | -0.515655603 | 0.003871324 | -0.0459882533318202 | 0.965789202275161 | -1 | TRUE | FALSE | 1 | Hahn_only | 0.169 | 0.3136 | FALSE | FALSE |
| DHRS4-AS1 | 0.209669031 | 0.001680979 | 0.0266990552023161 | 0.968005668948037 | 1 | TRUE | FALSE | 1 | Hahn_only | 0.201 | 0.00884 | TRUE | TRUE |
| PER1 | -1.205985422 | 3.53766E-14 | -0.0216260309202377 | 0.970206165296516 | -1 | TRUE | FALSE | 1 | Hahn_only | -1.233 | 3.847E-10 | TRUE | TRUE |
| PCDH12 | 0.817861912 | 1.11909E-15 | 0.0176006357569795 | 0.970329162818324 | 1 | TRUE | FALSE | 1 | Hahn_only | 0.252 | 0.03697 | TRUE | TRUE |
| RCL1 | -0.343526643 | 0.0000020151 | -0.0185396264732842 | 0.970329162818324 | -1 | TRUE | FALSE | 1 | Hahn_only | -0.408 | 0.00001577 | TRUE | TRUE |
| SFT2D1 | 0.19029258 | 0.0000154835 | 0.016771815389412 | 0.970329162818324 | 1 | TRUE | FALSE | 1 | Hahn_only | -0.071 | 0.2033 | FALSE | FALSE |
| MAP3K9 | -0.912514028 | 2.69733E-15 | -0.0348250785579969 | 0.970671248598074 | -1 | TRUE | FALSE | 1 | Hahn_only | -0.271 | 0.1412 | TRUE | FALSE |
| MEGF8 | -0.199725467 | 0.002362408 | -0.010480756898031 | 0.968312284539535 | -1 | TRUE | FALSE | 1 | Hahn_only | 0.034 | 0.6715 | FALSE | FALSE |
| OSBPL1A | -0.401063684 | 4.52694E-16 | -0.0108122580968051 | 0.97068102717623 | -1 | TRUE | FALSE | 1 | Hahn_only | -0.032 | 0.7562 | TRUE | FALSE |
| TLCD2 | -1.090811593 | 4.39422E-26 | -0.030156507901666 | 0.970691754905075 | -1 | TRUE | FALSE | 1 | Hahn_only | -0.844 | 0.00052 | TRUE | TRUE |
| TNK2 | 0.494827715 | 0.0000452335 | 0.023641222921102 | 0.970650457237218 | 1 | TRUE | FALSE | 1 | Hahn_only | 0.412 | 0.00008537 | TRUE | TRUE |
| TBC1D4 | -0.415397766 | 0.0000000281627 | -0.0108559411425804 | 0.970892584294332 | -1 | TRUE | FALSE | 1 | Hahn_only | -0.219 | 0.1263 | TRUE | FALSE |
| DCUN1D3 | -0.687504602 | 1.75992E-17 | -0.0177522472947119 | 0.970903214460753 | -1 | TRUE | FALSE | 1 | Hahn_only | | | | FALSE |
| TEAD1 | -0.558981821 | 5.27834E-16 | -0.0082509190626268 | 0.970903214460753 | -1 | TRUE | FALSE | 1 | Hahn_only | -0.067 | 0.354 | TRUE | FALSE |
| RHOQP2 | -0.27305995 | 0.003913819 | -0.039716746037155 | 0.967051770627403 | -1 | TRUE | FALSE | 1 | Hahn_only | | | | FALSE |
| NPHP4 | -0.228655881 | 0.032617847 | -0.0416944962184009 | 0.938456117604296 | -1 | TRUE | FALSE | 1 | Hahn_only | -0.376 | 0.0007252 | TRUE | TRUE |
| KIAA0040 | -1.08730399 | 3.14878E-24 | -0.0185887178247401 | 0.971209223373175 | -1 | TRUE | FALSE | 1 | Hahn_only | -0.504 | 0.001953 | TRUE | TRUE |
| PIM1 | -2.037576755 | 2.5428E-20 | -0.0423548292303861 | 0.971209223373175 | -1 | TRUE | FALSE | 1 | Hahn_only | -1.367 | 0.009798 | TRUE | TRUE |
| TNFRSF1A | -0.718026936 | 2.3027E-19 | -0.015752015279797 | 0.971209223373175 | -1 | TRUE | FALSE | 1 | Hahn_only | -0.399 | 0.002551 | TRUE | TRUE |
| NME5 | 0.953110067 | 7.40536E-16 | 0.0457583504959467 | 0.971209223373175 | 1 | TRUE | FALSE | 1 | Hahn_only | 0.939 | 0.0000001524 | TRUE | TRUE |
| HES4 | 0.573639524 | 0.000000108557 | 0.021337841417617 | 0.971209223373175 | 1 | TRUE | FALSE | 1 | Hahn_only | 0.296 | 0.191 | TRUE | FALSE |
| ZNF398 | -0.232235193 | 0.000000541695 | -0.0122342890723904 | 0.971209223373175 | -1 | TRUE | FALSE | 1 | Hahn_only | -0.077 | 0.157 | TRUE | FALSE |
| FAM167B | -0.866464013 | 0.0000022201 | -0.0582255846522486 | 0.971209223373175 | -1 | TRUE | FALSE | 1 | Hahn_only | | | | FALSE |
| HNRNPR | -0.169577827 | 0.00000292687 | -0.0079102601248791 | 0.971209223373175 | -1 | TRUE | FALSE | 1 | Hahn_only | -0.079 | 0.287 | TRUE | FALSE |
| HLA-B | 0.442677043 | 0.0000188662 | 0.0122146708102649 | 0.971209223373175 | 1 | TRUE | FALSE | 1 | Hahn_only | 0.763 | 0.0009176 | TRUE | TRUE |
| SLC7A1 | -1.261956732 | 1.39349E-28 | -0.0255549786317672 | 0.971301291376286 | -1 | TRUE | FALSE | 1 | Hahn_only | -0.806 | 0.00007185 | TRUE | TRUE |
| PAPOLG | -0.112058509 | 0.011537636 | -0.0197014355299623 | 0.95979972737452 | -1 | TRUE | FALSE | 1 | Hahn_only | -0.077 | 0.1308 | TRUE | FALSE |
| DCTN2 | -0.12187634 | 0.000122366 | -0.0100245960734341 | 0.971301291376286 | -1 | TRUE | FALSE | 1 | Hahn_only | -0.17 | 0.01368 | TRUE | TRUE |
| TMEM62 | -0.1852011 | 0.000913742 | -0.0151128012027512 | 0.970650457237218 | -1 | TRUE | FALSE | 1 | Hahn_only | 0.062 | 0.3432 | FALSE | FALSE |
| GPN3 | -0.121277807 | 0.028778677 | -0.0307144821234187 | 0.942940344353221 | -1 | TRUE | FALSE | 1 | Hahn_only | -0.078 | 0.4098 | TRUE | FALSE |
| RBMX2 | 0.208575086 | 0.000239128 | 0.0178466902634839 | 0.971504183130079 | 1 | TRUE | FALSE | 1 | Hahn_only | 0.084 | 0.3217 | TRUE | FALSE |
| DSE | -0.436049603 | 7.46826E-12 | -0.0191689397327145 | 0.971848421018342 | -1 | TRUE | FALSE | 1 | Hahn_only | 0.113 | 0.1723 | FALSE | FALSE |
| POPDC3 | -0.616876225 | 5.73152E-12 | -0.0171840340197049 | 0.972150060463634 | -1 | TRUE | FALSE | 1 | Hahn_only | -0.234 | 0.2491 | TRUE | FALSE |

| gene | hahn_logFC | hahn_padj | meyer_logFC | meyer_FDR | direction | sig_hahn | sig_meyer | n_sig_bulk | sig_source | sc_logFC_pseudobulk | sc_adjP_pseudobulk | sc_same_direction | sc_sig_adjP_lt0.05 |
|---|---|---|---|---|---|---|---|---|---|---|---|---|---|
| SPATS2L | -0.84283287 | 2.06144E-10 | -0.0142456631408418 | 0.972150060463634 | -1 | TRUE | FALSE | 1 | Hahn_only | -0.163 | 0.0759 | TRUE | FALSE |
| RNF145 | -0.31439201 | 0.00000000320582 | -0.0147829788452292 | 0.972150060463634 | -1 | TRUE | FALSE | 1 | Hahn_only | -0.152 | 0.01124 | TRUE | TRUE |
| RCC1 | -0.526321022 | 0.0000000149629 | -0.0316375072288089 | 0.972150060463634 | -1 | TRUE | FALSE | 1 | Hahn_only | -0.524 | 0.001402 | TRUE | TRUE |
| VPS26A | -0.271330595 | 0.0000000160723 | -0.011633054012804 | 0.972150060463634 | -1 | TRUE | FALSE | 1 | Hahn_only | -0.185 | 0.0005309 | TRUE | TRUE |
| EIF2A | -0.261718255 | 0.0000000448832 | -0.0126000292570562 | 0.972150060463634 | -1 | TRUE | FALSE | 1 | Hahn_only | 0.021 | 0.7341 | FALSE | FALSE |
| YRDC | -0.324556756 | 0.000000162333 | -0.0282359554577031 | 0.972150060463634 | -1 | TRUE | FALSE | 1 | Hahn_only | -0.376 | 0.01233 | TRUE | TRUE |
| ZKSCAN4 | 0.326309111 | 0.00000780308 | 0.0279079595467138 | 0.972150060463634 | 1 | TRUE | FALSE | 1 | Hahn_only | 0.13 | 0.1783 | TRUE | FALSE |
| RAB11FIP2 | -0.369651727 | 7.43674E-11 | -0.0089785840875797 | 0.972297662829521 | -1 | TRUE | FALSE | 1 | Hahn_only | 0.103 | 0.08326 | FALSE | FALSE |
| SLC9B2 | -0.736166859 | 2.43406E-12 | -0.0265686571491374 | 0.972301822411811 | -1 | TRUE | FALSE | 1 | Hahn_only | -0.27 | 0.05974 | TRUE | FALSE |
| UPF2 | -0.31225519 | 0.0000000036413 | -0.0089429738722321 | 0.972301822411811 | -1 | TRUE | FALSE | 1 | Hahn_only | -0.072 | 0.05891 | TRUE | FALSE |
| CTHRC1 | 1.603963798 | 9.62866E-15 | 0.0629163959309002 | 0.972310960523959 | 1 | TRUE | FALSE | 1 | Hahn_only | 0.2 | 0.08721 | TRUE | FALSE |
| STAM2 | -0.266762231 | 0.00000609917 | -0.010191234727508 | 0.972344613410797 | -1 | TRUE | FALSE | 1 | Hahn_only | 0.188 | 0.001207 | FALSE | TRUE |
| HIPK3 | -0.572531137 | 2.49821E-14 | -0.0085564230596629 | 0.972610510135652 | -1 | TRUE | FALSE | 1 | Hahn_only | -0.443 | 0.00001407 | TRUE | TRUE |
| ZBTB11-AS1 | 0.266417296 | 0.002105108 | 0.0218140797842743 | 0.970577451225327 | 1 | TRUE | FALSE | 1 | Hahn_only | 0.07 | 0.7012 | TRUE | FALSE |
| NPTX2 | -3.05421345 | 4.32292E-20 | -0.0772178011966793 | 0.972685685809103 | -1 | TRUE | FALSE | 1 | Hahn_only | -3.117 | 9.886E-10 | TRUE | TRUE |
| PYCR3 | 0.243500386 | 0.008797287 | 0.054881662995169 | 0.963926874430921 | 1 | TRUE | FALSE | 1 | Hahn_only | -0.062 | 0.7188 | FALSE | FALSE |
| HSD17B14 | 0.409919183 | 0.045133349 | 0.109343117976632 | 0.927630263167792 | 1 | TRUE | FALSE | 1 | Hahn_only | 0.078 | 0.6412 | TRUE | FALSE |
| ABCC4 | -1.173956289 | 6.3125E-17 | -0.0241717674809729 | 0.972981894726352 | -1 | TRUE | FALSE | 1 | Hahn_only | -0.213 | 0.2214 | TRUE | FALSE |
| ATP1A1-AS1 | 0.813607669 | 4.60164E-11 | 0.0259994661328288 | 0.972981894726352 | 1 | TRUE | FALSE | 1 | Hahn_only | -0.253 | 0.007597 | FALSE | TRUE |
| FLNB | -0.50556146 | 0.00000000176082 | -0.0120204798995576 | 0.972981894726352 | -1 | TRUE | FALSE | 1 | Hahn_only | 0.007 | 0.9729 | FALSE | FALSE |
| PRIMA1 | -0.658241608 | 0.0000131717 | -0.0321227899388719 | 0.972981894726352 | -1 | TRUE | FALSE | 1 | Hahn_only | -0.27 | 0.2742 | TRUE | FALSE |
| DNAJA1 | -0.212173396 | 0.002623753 | -0.0181531048644696 | 0.970650457237218 | -1 | TRUE | FALSE | 1 | Hahn_only | 0.292 | 0.08156 | FALSE | FALSE |
| POLR2I | 0.263147704 | 0.001025903 | 0.0121886431215718 | 0.972301822411811 | 1 | TRUE | FALSE | 1 | Hahn_only | | | | FALSE |
| PPP1R35 | 0.258874487 | 0.001831271 | 0.0271238997862117 | 0.971595867994495 | 1 | TRUE | FALSE | 1 | Hahn_only | -0.419 | 0.001893 | FALSE | TRUE |
| F8A1 | -0.378978394 | 0.031378546 | -0.0574208880157648 | 0.942127412201385 | -1 | TRUE | FALSE | 1 | Hahn_only | | | | FALSE |
| INO80C | 0.563935745 | 3.3536E-18 | 0.0223792100944319 | 0.973507877492583 | 1 | TRUE | FALSE | 1 | Hahn_only | 0.524 | 0.0000003089 | TRUE | TRUE |
| PPTC7 | -0.837629067 | 1.40441E-29 | -0.0112634435184134 | 0.973507877492583 | -1 | TRUE | FALSE | 1 | Hahn_only | -0.714 | 0.000005243 | TRUE | TRUE |
| AL158212.3 | 0.118152803 | 0.031059054 | 0.0361891906057775 | 0.942992350463129 | 1 | TRUE | FALSE | 1 | Hahn_only | -0.233 | 0.2541 | FALSE | FALSE |
| LIPT1 | 0.162236434 | 0.027993961 | 0.0463913144038469 | 0.946125275980257 | 1 | TRUE | FALSE | 1 | Hahn_only | | | | FALSE |
| VSIG10 | 0.210208428 | 0.003553643 | 0.0184978336611071 | 0.970650457237218 | 1 | TRUE | FALSE | 1 | Hahn_only | 0.247 | 0.02194 | TRUE | TRUE |
| CREB5 | 0.464977093 | 0.005429819 | 0.0266051880374458 | 0.968780248953319 | 1 | TRUE | FALSE | 1 | Hahn_only | 0.387 | 0.01237 | TRUE | TRUE |
| MBD3 | -0.328229556 | 0.00000139027 | -0.0202546345241169 | 0.97427905523199 | -1 | TRUE | FALSE | 1 | Hahn_only | -0.311 | 0.0001339 | TRUE | TRUE |
| P4HTM | 0.186779337 | 0.007851141 | 0.0165270694598712 | 0.96657208498732 | 1 | TRUE | FALSE | 1 | Hahn_only | 0.122 | 0.1502 | TRUE | FALSE |
| ZBTB49 | 0.26953886 | 0.001709467 | 0.0233668898384223 | 0.972731443939947 | 1 | TRUE | FALSE | 1 | Hahn_only | 0.213 | 0.02503 | TRUE | TRUE |
| N4BP2 | -0.600969254 | 0.000000053493 | -0.0143746512028692 | 0.974587546087911 | -1 | TRUE | FALSE | 1 | Hahn_only | 0.065 | 0.3873 | FALSE | FALSE |
| ELK1 | -0.595022691 | 7.26111E-30 | -0.0135696365797037 | 0.974845094289394 | -1 | TRUE | FALSE | 1 | Hahn_only | -0.425 | 0.00009797 | TRUE | TRUE |
| LCORL | -0.274772436 | 0.0000721826 | -0.0104389191856607 | 0.974841338841897 | -1 | TRUE | FALSE | 1 | Hahn_only | 0.013 | 0.8396 | FALSE | FALSE |
| POLR1D | -0.157009559 | 0.002045526 | -0.0118788057768735 | 0.973104791178993 | -1 | TRUE | FALSE | 1 | Hahn_only | 0.07 | 0.2509 | FALSE | FALSE |
| SYNCRIP | -0.380845958 | 9.10806E-22 | -0.0075716777003719 | 0.975218894247782 | -1 | TRUE | FALSE | 1 | Hahn_only | -0.398 | 0.0000008785 | TRUE | TRUE |
| CCDC115 | 0.517939619 | 5.00115E-23 | 0.0180662166302585 | 0.975385964065122 | 1 | TRUE | FALSE | 1 | Hahn_only | 0.813 | 0.04422 | TRUE | TRUE |
| RBPMS2 | -0.534753282 | 9.30638E-18 | -0.011452930951206 | 0.975385964065122 | -1 | TRUE | FALSE | 1 | Hahn_only | -0.565 | 0.00002173 | TRUE | TRUE |
| ASB11 | -0.677103925 | 1.08825E-11 | -0.0119116728534186 | 0.975385964065122 | -1 | TRUE | FALSE | 1 | Hahn_only | -0.205 | 0.4664 | TRUE | FALSE |
| TLK1 | -0.224059854 | 0.000000500722 | -0.0072694683822357 | 0.975385964065122 | -1 | TRUE | FALSE | 1 | Hahn_only | -0.046 | 0.2893 | TRUE | FALSE |
| SNX25 | -0.278174265 | 0.00000152465 | -0.010605540506345 | 0.975385964065122 | -1 | TRUE | FALSE | 1 | Hahn_only | -0.256 | 0.0003568 | TRUE | TRUE |
| DISP1 | 0.452255254 | 0.0000163526 | 0.0179339339839489 | 0.975385964065122 | 1 | TRUE | FALSE | 1 | Hahn_only | 0.658 | 0.000003584 | TRUE | TRUE |
| KTN1-AS1 | 0.39691156 | 0.0000641789 | 0.0256725034257936 | 0.975385964065122 | 1 | TRUE | FALSE | 1 | Hahn_only | 0.251 | 0.002598 | TRUE | TRUE |
| KCNB1 | -1.383901575 | 2.3717E-23 | -0.0267357600537356 | 0.975710793511237 | -1 | TRUE | FALSE | 1 | Hahn_only | -0.156 | 0.5031 | TRUE | FALSE |
| UBQLN2 | 0.113863614 | 0.004244956 | 0.0111899912407722 | 0.971504183130079 | 1 | TRUE | FALSE | 1 | Hahn_only | | | | FALSE |
| MRPL52 | 0.311795287 | 0.00000000708805 | 0.0127694257175675 | 0.975755847034213 | 1 | TRUE | FALSE | 1 | Hahn_only | 0.097 | 0.3148 | TRUE | FALSE |
| DOCK7 | 0.13880552 | 0.016497065 | 0.0135134296190088 | 0.959322273164774 | 1 | TRUE | FALSE | 1 | Hahn_only | 0.249 | 0.0004937 | TRUE | TRUE |
| SLC19A2 | -1.355509282 | 2.52757E-19 | -0.0187560975716604 | 0.976110116155788 | -1 | TRUE | FALSE | 1 | Hahn_only | -1.56 | 0.0000001658 | TRUE | TRUE |
| TMEM254 | 0.517147491 | 2.13122E-15 | 0.0213544944601022 | 0.976150529819318 | 1 | TRUE | FALSE | 1 | Hahn_only | 0.257 | 0.00653 | TRUE | TRUE |
| FAM200A | 0.15905769 | 0.015596432 | 0.0289470028968216 | 0.960682444049047 | 1 | TRUE | FALSE | 1 | Hahn_only | -0.182 | 0.06601 | FALSE | FALSE |
| CPEB3 | 0.529351736 | 5.2037E-12 | 0.0119711176601131 | 0.976326504245489 | 1 | TRUE | FALSE | 1 | Hahn_only | 0.193 | 0.0747 | TRUE | FALSE |
| GABPB1-AS1 | 0.552194058 | 0.00787132 | 0.0274015115319845 | 0.96870385606877 | 1 | TRUE | FALSE | 1 | Hahn_only | 0.079 | 0.7 | TRUE | FALSE |
| SUZ12P1 | 0.386238154 | 0.00143673 | 0.0128319783746516 | 0.975243077787802 | 1 | TRUE | FALSE | 1 | Hahn_only | | | | FALSE |

| gene | hahn_logFC | hahn_padj | meyer_logFC | meyer_FDR | direction | sig_hahn | sig_meyer | n_sig_bulk | sig_source | sc_logFC_pseudobulk | sc_adjP_pseudobulk | sc_same_direction | sc_sig_adjP_lt0.05 |
|---|---|---|---|---|---|---|---|---|---|---|---|---|---|
| TRMT10A | 0.210640665 | 0.010360757 | 0.0264636354243033 | 0.966376353080948 | 1 | TRUE | FALSE | 1 | Hahn_only | 0.059 | 0.713 | TRUE | FALSE |
| NSD3 | -0.119952924 | 0.024670811 | -0.011348579859834 | 0.95214910594602 | -1 | TRUE | FALSE | 1 | Hahn_only | 0.083 | 0.06149 | FALSE | FALSE |
| AC138393.1 | 0.454113066 | 0.00000469802 | 0.0165602538549608 | 0.976815564028892 | 1 | TRUE | FALSE | 1 | Hahn_only | | | | FALSE |
| WDR12 | -0.21780167 | 0.0000580125 | -0.0132860077018838 | 0.976815564028892 | -1 | TRUE | FALSE | 1 | Hahn_only | 0.112 | 0.09042 | FALSE | FALSE |
| CGGBP1 | -0.28137984 | 0.0000000145341 | -0.0077949950910337 | 0.976963449428716 | -1 | TRUE | FALSE | 1 | Hahn_only | 0.012 | 0.7815 | FALSE | FALSE |
| DSP | -0.431933181 | 0.00000249325 | -0.0117591114521881 | 0.976963449428716 | -1 | TRUE | FALSE | 1 | Hahn_only | -0.403 | 0.03362 | TRUE | TRUE |
| ATP2A3 | 0.542442975 | 0.0000141052 | 0.0192935530893324 | 0.976963449428716 | 1 | TRUE | FALSE | 1 | Hahn_only | 0.866 | 0.0001054 | TRUE | TRUE |
| SUV39H1 | -0.174237407 | 0.021792196 | -0.0462210890545 | 0.955239746536448 | -1 | TRUE | FALSE | 1 | Hahn_only | -0.02 | 0.9208 | TRUE | FALSE |
| ZC2HC1A | 0.187714542 | 0.048337049 | 0.0414672540284296 | 0.92905584206622 | 1 | TRUE | FALSE | 1 | Hahn_only | 0.434 | 0.0009819 | TRUE | TRUE |
| MTRF1L | -0.470983178 | 3.44479E-17 | -0.0134326239043456 | 0.9774653728215 | -1 | TRUE | FALSE | 1 | Hahn_only | -0.188 | 0.00413 | TRUE | TRUE |
| SPAAR | -0.623009127 | 0.00000000722183 | -0.0172475876182357 | 0.977496352405434 | -1 | TRUE | FALSE | 1 | Hahn_only | -0.098 | 0.5963 | TRUE | FALSE |
| PPIC | 0.253725809 | 0.0000136014 | 0.0101676588432184 | 0.977532592860625 | 1 | TRUE | FALSE | 1 | Hahn_only | 0.135 | 0.4328 | TRUE | FALSE |
| MOAP1 | 0.284459714 | 6.32813E-10 | 0.0066916573414379 | 0.977560254289539 | 1 | TRUE | FALSE | 1 | Hahn_only | -0.08 | 0.8325 | FALSE | FALSE |
| RHOB | -0.568019932 | 0.00000705179 | -0.018920986638498 | 0.977560254289539 | -1 | TRUE | FALSE | 1 | Hahn_only | | | | FALSE |
| RTL8C | 0.163273997 | 0.009641978 | 0.0109135106408196 | 0.967927126446078 | 1 | TRUE | FALSE | 1 | Hahn_only | -0.613 | 0.04024 | FALSE | TRUE |
| ZNF853 | 0.274872768 | 0.002519748 | 0.0161282996992876 | 0.975197505707782 | 1 | TRUE | FALSE | 1 | Hahn_only | 1.076 | 0.000563 | TRUE | TRUE |
| GATC | -0.357780776 | 0.0000000177976 | -0.0139135660335857 | 0.97778733244446 | -1 | TRUE | FALSE | 1 | Hahn_only | -0.088 | 0.1843 | TRUE | FALSE |
| CCSAP | 0.23707272 | 0.015598737 | 0.0317188941840034 | 0.962239276510259 | 1 | TRUE | FALSE | 1 | Hahn_only | -0.01 | 0.9497 | FALSE | FALSE |
| ALPL | -1.01241018 | 4.42263E-15 | -0.0229815804741594 | 0.977870839199425 | -1 | TRUE | FALSE | 1 | Hahn_only | -1.06 | 0.0007159 | TRUE | TRUE |
| CTCF | -0.121335888 | 0.006519408 | -0.0103498279057602 | 0.971504183130079 | -1 | TRUE | FALSE | 1 | Hahn_only | 0.047 | 0.4203 | FALSE | FALSE |
| CNTROB | 0.116696557 | 0.03786615 | 0.0249937261216453 | 0.940171412774534 | 1 | TRUE | FALSE | 1 | Hahn_only | 0.193 | 0.0636 | TRUE | FALSE |
| ALG6 | 0.168483555 | 0.015220867 | 0.0350300573455229 | 0.962893733878253 | 1 | TRUE | FALSE | 1 | Hahn_only | 0.114 | 0.07237 | TRUE | FALSE |
| CBR4 | 0.163912979 | 0.007558632 | 0.0111792409765859 | 0.970650457237218 | 1 | TRUE | FALSE | 1 | Hahn_only | -0.65 | 0.0000001288 | FALSE | TRUE |
| TUBGCP4 | -0.333888023 | 0.0000000142728 | -0.0137515337073943 | 0.978659346518301 | -1 | TRUE | FALSE | 1 | Hahn_only | -0.198 | 0.005012 | TRUE | TRUE |
| PPFIA3 | 0.182293482 | 0.046317899 | 0.0687136860481036 | 0.932368225742077 | 1 | TRUE | FALSE | 1 | Hahn_only | 0.216 | 0.4208 | TRUE | FALSE |
| USP51 | 0.855181542 | 4.37724E-23 | 0.0257281732705716 | 0.978753597717005 | 1 | TRUE | FALSE | 1 | Hahn_only | 0.569 | 0.01909 | TRUE | TRUE |
| KLRD1 | 1.385682117 | 1.04084E-18 | 0.0264757165497138 | 0.97878666419385 | 1 | TRUE | FALSE | 1 | Hahn_only | 0.413 | 0.025 | TRUE | TRUE |
| PIGF | 0.254689268 | 0.000037733 | 0.0165096546956664 | 0.978761836075106 | 1 | TRUE | FALSE | 1 | Hahn_only | 0.01 | 0.9124 | TRUE | FALSE |
| MET | -0.507534953 | 0.0000000354094 | -0.0131040737828592 | 0.978819969073554 | -1 | TRUE | FALSE | 1 | Hahn_only | -0.13 | 0.3759 | TRUE | FALSE |
| DCAF8 | 0.149164315 | 0.000582511 | 0.0071218815510378 | 0.978277552435081 | 1 | TRUE | FALSE | 1 | Hahn_only | -0.191 | 0.0007621 | FALSE | TRUE |
| CEP350 | -0.44554295 | 0.0000000418447 | -0.0046960915699966 | 0.978926342684541 | -1 | TRUE | FALSE | 1 | Hahn_only | -0.257 | 0.000003806 | TRUE | TRUE |
| AC007566.1 | 0.488531249 | 0.002262542 | 0.0205587513142171 | 0.976674410006273 | 1 | TRUE | FALSE | 1 | Hahn_only | 0.074 | 0.4222 | TRUE | FALSE |
| STRN4 | -0.33879334 | 9.38607E-13 | -0.0105129804714494 | 0.978937202108193 | -1 | TRUE | FALSE | 1 | Hahn_only | -0.238 | 0.0004537 | TRUE | TRUE |
| PIGC | -0.236938157 | 4.9441E-10 | -0.0130373020457915 | 0.978937202108193 | -1 | TRUE | FALSE | 1 | Hahn_only | 0.184 | 0.03087 | FALSE | TRUE |
| RBM41 | -0.420218326 | 0.000000107536 | -0.0087055604679662 | 0.978937202108193 | -1 | TRUE | FALSE | 1 | Hahn_only | 0.102 | 0.05 | FALSE | FALSE |
| HIVEP1 | -0.334321603 | 0.00000141353 | -0.0094866846522617 | 0.978937202108193 | -1 | TRUE | FALSE | 1 | Hahn_only | 0.192 | 0.009461 | FALSE | TRUE |
| SPC24 | -0.690253822 | 0.0000131447 | -0.0291944539752684 | 0.978937202108193 | -1 | TRUE | FALSE | 1 | Hahn_only | -0.997 | 0.00001549 | TRUE | TRUE |
| PRELID3B | -0.29349602 | 0.00000000235549 | -0.0116342323412774 | 0.978968653032926 | -1 | TRUE | FALSE | 1 | Hahn_only | | | | FALSE |
| LPCAT3 | -0.859606898 | 2.28563E-23 | -0.0136758033218969 | 0.979035451154194 | -1 | TRUE | FALSE | 1 | Hahn_only | -0.617 | 0.0000002747 | TRUE | TRUE |
| XPOT | -0.333231754 | 7.46599E-18 | -0.0092603851449631 | 0.979035451154194 | -1 | TRUE | FALSE | 1 | Hahn_only | -0.162 | 0.01763 | TRUE | TRUE |
| AC016065.1 | 1.012775518 | 8.60211E-12 | 0.0503578551195296 | 0.979035451154194 | 1 | TRUE | FALSE | 1 | Hahn_only | | | | FALSE |
| PPP1R12B | 0.254457787 | 0.007911619 | 0.0138745671878947 | 0.971209223373175 | 1 | TRUE | FALSE | 1 | Hahn_only | 0.117 | 0.6102 | TRUE | FALSE |
| CLK3 | 0.208581732 | 0.000506591 | 0.0079893125760252 | 0.978659346518301 | 1 | TRUE | FALSE | 1 | Hahn_only | 0.111 | 0.05662 | TRUE | FALSE |
| TM9SF4 | -0.114426048 | 0.000360952 | -0.0070934689508844 | 0.978937202108193 | -1 | TRUE | FALSE | 1 | Hahn_only | -0.109 | 0.0259 | TRUE | TRUE |
| EPHX2 | 1.097206001 | 7.06804E-23 | 0.011793228603045 | 0.979361009526276 | 1 | TRUE | FALSE | 1 | Hahn_only | 0.546 | 0.002269 | TRUE | TRUE |
| KCTD13 | 0.543716624 | 4.91981E-10 | 0.0143774022183535 | 0.979361009526276 | 1 | TRUE | FALSE | 1 | Hahn_only | 0.085 | 0.2511 | TRUE | FALSE |
| MRPL1 | 0.209886439 | 0.00194843 | 0.0151407550681242 | 0.977496352405434 | 1 | TRUE | FALSE | 1 | Hahn_only | 0.109 | 0.0734 | TRUE | FALSE |
| PNMT | -0.799055522 | 0.00000000847694 | -0.0348786854575598 | 0.979451968189872 | -1 | TRUE | FALSE | 1 | Hahn_only | -0.992 | 0.00005103 | TRUE | TRUE |
| RTL9 | -0.731678759 | 0.0000000224283 | -0.0516083694265504 | 0.979451968189872 | -1 | TRUE | FALSE | 1 | Hahn_only | -0.636 | 0.006882 | TRUE | TRUE |
| HAND2-AS1 | 0.25877489 | 0.000567484 | 0.0101601228719982 | 0.978937202108193 | 1 | TRUE | FALSE | 1 | Hahn_only | 0.309 | 0.1003 | TRUE | FALSE |
| NBPF8 | 0.36711602 | 0.004730827 | 0.0290274532275834 | 0.974841338841897 | 1 | TRUE | FALSE | 1 | Hahn_only | | | | FALSE |
| ZDHHC2 | -0.373615854 | 0.048084054 | -0.0890985780994947 | 0.931492909954005 | -1 | TRUE | FALSE | 1 | Hahn_only | -0.048 | 0.7473 | TRUE | FALSE |
| SLC45A1 | -0.430881552 | 0.000136487 | -0.0349877332970508 | 0.979470102309977 | -1 | TRUE | FALSE | 1 | Hahn_only | -0.648 | 0.00001457 | TRUE | TRUE |
| CCNB1 | 0.229942834 | 0.018270471 | 0.0522580589242262 | 0.96137267845356 | 1 | TRUE | FALSE | 1 | Hahn_only | | | | FALSE |
| RANGAP1 | -0.459226656 | 5.42872E-21 | -0.008296856693861 | 0.979885601122818 | -1 | TRUE | FALSE | 1 | Hahn_only | -0.318 | 0.0001024 | TRUE | TRUE |
| KATNA1 | -0.108445878 | 0.023336876 | -0.0195307126736465 | 0.956729491057307 | -1 | TRUE | FALSE | 1 | Hahn_only | -0.174 | 0.002825 | TRUE | TRUE |

| gene | hahn_logFC | hahn_padj | meyer_logFC | meyer_FDR | direction | sig_hahn | sig_meyer | n_sig_bulk | sig_source | sc_logFC_pseudobulk | sc_adjP_pseudobulk | sc_same_direction | sc_sig_adjP_lt0.05 |
|---|---|---|---|---|---|---|---|---|---|---|---|---|---|
| MPEG1 | -0.470960381 | 0.040384244 | -0.0568223594058373 | 0.939684968614701 | -1 | TRUE | FALSE | 1 | Hahn_only | -0.275 | 0.3403 | TRUE | FALSE |
| DMAP1 | 0.351429488 | 9.95634E-12 | 0.0096692480882866 | 0.980075062101805 | 1 | TRUE | FALSE | 1 | Hahn_only | 0.202 | 0.0182 | TRUE | TRUE |
| ZNF415 | 0.254880488 | 0.000531969 | 0.0148874915336598 | 0.979555761099162 | 1 | TRUE | FALSE | 1 | Hahn_only | 0.42 | 0.004298 | TRUE | TRUE |
| TMEM161B | -0.197239579 | 0.003939379 | -0.0135555576739356 | 0.976270343533743 | -1 | TRUE | FALSE | 1 | Hahn_only | -0.15 | 0.0139 | TRUE | TRUE |
| ACAD8 | 0.348481882 | 2.95791E-13 | 0.0074215515397913 | 0.9802310669526 | 1 | TRUE | FALSE | 1 | Hahn_only | -0.325 | 0.0003865 | FALSE | TRUE |
| COG1 | -0.086679879 | 0.024288761 | -0.015843770428185 | 0.956003269183405 | -1 | TRUE | FALSE | 1 | Hahn_only | -0.091 | 0.1736 | TRUE | FALSE |
| RHOQ | -0.260928622 | 0.0000152441 | -0.0070894418604445 | 0.980594450699574 | -1 | TRUE | FALSE | 1 | Hahn_only | -0.536 | 0.0000259 | TRUE | TRUE |
| PLA2G5 | -0.301459887 | 0.0000215521 | -0.0119624524468425 | 0.980665260416229 | -1 | TRUE | FALSE | 1 | Hahn_only | -1.171 | 0.000000006614 | TRUE | TRUE |
| WDR92 | 0.560867609 | 2.07048E-15 | 0.0251807942833526 | 0.980747136246329 | 1 | TRUE | FALSE | 1 | Hahn_only | 0.226 | 0.0001456 | TRUE | TRUE |
| GIT1 | -0.412300161 | 5.17512E-17 | -0.0088726798691719 | 0.980793789831951 | -1 | TRUE | FALSE | 1 | Hahn_only | -0.027 | 0.7584 | TRUE | FALSE |
| SIRT5 | 0.30267446 | 0.00000000216415 | 0.0107813306796594 | 0.980793789831951 | 1 | TRUE | FALSE | 1 | Hahn_only | 0.198 | 0.1657 | TRUE | FALSE |
| LINC02137 | -1.939885993 | 0.00000000452822 | -0.0430530274698054 | 0.980793789831951 | -1 | TRUE | FALSE | 1 | Hahn_only | -1.266 | 0.000748 | TRUE | TRUE |
| PARP10 | 0.838601464 | 2.02433E-21 | 0.0176731714291078 | 0.980879810037983 | 1 | TRUE | FALSE | 1 | Hahn_only | 0.339 | 0.006635 | TRUE | TRUE |
| Z99129.4 | -0.250454004 | 0.002124387 | -0.0196961186141447 | 0.978836773812129 | -1 | TRUE | FALSE | 1 | Hahn_only | | | | FALSE |
| CP | -0.744259037 | 0.015189639 | -0.10992773073018 | 0.965789202275161 | -1 | TRUE | FALSE | 1 | Hahn_only | -0.176 | 0.6099 | TRUE | FALSE |
| COG7 | 0.376837706 | 1.41543E-14 | 0.0085039456530093 | 0.981198159592716 | 1 | TRUE | FALSE | 1 | Hahn_only | 0.269 | 0.00001426 | TRUE | TRUE |
| STRIP2 | 0.619975607 | 0.0000000278851 | 0.0137561962331963 | 0.981198159592716 | 1 | TRUE | FALSE | 1 | Hahn_only | 0.499 | 0.004798 | TRUE | TRUE |
| WDR83 | -0.183354781 | 0.018029842 | -0.0285297405139381 | 0.963274454478972 | -1 | TRUE | FALSE | 1 | Hahn_only | -0.08 | 0.306 | TRUE | FALSE |
| BCAP31 | -0.299607569 | 1.26885E-11 | -0.0085251641177321 | 0.981373789142017 | -1 | TRUE | FALSE | 1 | Hahn_only | -0.36 | 0.00005136 | TRUE | TRUE |
| NDUFS6 | 0.141985698 | 0.021502637 | 0.0179825019234893 | 0.960136431623404 | 1 | TRUE | FALSE | 1 | Hahn_only | -0.946 | 0.00001775 | FALSE | TRUE |
| TMEM116 | -0.199809603 | 0.003328818 | -0.0093949994283858 | 0.978664014014825 | -1 | TRUE | FALSE | 1 | Hahn_only | -0.502 | 0.0215 | TRUE | TRUE |
| FIBIN | -1.305038144 | 2.68741E-16 | -0.0358290434900391 | 0.98225043512588 | -1 | TRUE | FALSE | 1 | Hahn_only | -2.863 | 0.000000004785 | TRUE | TRUE |
| FCHO2 | -0.151225378 | 0.012009785 | -0.0116674136525585 | 0.97026341244572 | -1 | TRUE | FALSE | 1 | Hahn_only | 0.12 | 0.1613 | FALSE | FALSE |
| TP53TG1 | 0.259976928 | 0.002977448 | 0.0198765849316035 | 0.979361009526276 | 1 | TRUE | FALSE | 1 | Hahn_only | 0.803 | 0.00001773 | TRUE | TRUE |
| TFEB | 0.157122503 | 0.003726168 | 0.0103186648452322 | 0.978664014014825 | 1 | TRUE | FALSE | 1 | Hahn_only | 0.217 | 0.002945 | TRUE | TRUE |
| FLII | -0.480860806 | 1.45538E-20 | -0.0070527993486773 | 0.982540654078242 | -1 | TRUE | FALSE | 1 | Hahn_only | -0.265 | 0.003638 | TRUE | TRUE |
| HMOX2 | -1.034795812 | 2.40145E-55 | -0.0071230178418034 | 0.982540654078242 | -1 | TRUE | FALSE | 1 | Hahn_only | -0.961 | 8.705E-11 | TRUE | TRUE |
| SLC25A12 | -0.325265917 | 4.14262E-15 | -0.0063244440494456 | 0.982540654078242 | -1 | TRUE | FALSE | 1 | Hahn_only | -0.063 | 0.6077 | TRUE | FALSE |
| RCCD1 | 0.396631766 | 0.000000307668 | 0.0101277386496316 | 0.982540654078242 | 1 | TRUE | FALSE | 1 | Hahn_only | 0.058 | 0.6576 | TRUE | FALSE |
| PABPC1 | -0.245529748 | 0.00001252 | -0.0088543830995877 | 0.982540654078242 | -1 | TRUE | FALSE | 1 | Hahn_only | -0.701 | 0.0000005225 | TRUE | TRUE |
| NKAP | 0.154657805 | 0.000303625 | 0.0098304657704131 | 0.98225043512588 | 1 | TRUE | FALSE | 1 | Hahn_only | 0.07 | 0.299 | TRUE | FALSE |
| FAM149A | 0.53560169 | 0.000000667137 | 0.0159374765546103 | 0.982560471702973 | 1 | TRUE | FALSE | 1 | Hahn_only | 0.698 | 0.0001189 | TRUE | TRUE |
| HAS2 | -1.219815884 | 0.00000151215 | -0.0400192912113834 | 0.982566607069408 | -1 | TRUE | FALSE | 1 | Hahn_only | -0.142 | 0.6423 | TRUE | FALSE |
| LINC01355 | 1.005374329 | 8.96352E-10 | 0.0154634283118559 | 0.982580119351714 | 1 | TRUE | FALSE | 1 | Hahn_only | 0.239 | 0.04738 | TRUE | TRUE |
| NDRG3 | 0.175778885 | 0.001217991 | 0.0101012422606846 | 0.981373789142017 | 1 | TRUE | FALSE | 1 | Hahn_only | 0.057 | 0.7308 | TRUE | FALSE |
| KIAA0355 | -0.230727125 | 0.0000792146 | -0.007263769142676 | 0.982540654078242 | -1 | TRUE | FALSE | 1 | Hahn_only | 0.042 | 0.6888 | FALSE | FALSE |
| SPTLC1 | -0.098340791 | 0.006474942 | -0.0116922576918979 | 0.976192465328667 | -1 | TRUE | FALSE | 1 | Hahn_only | -0.068 | 0.2135 | TRUE | FALSE |
| APBA3 | 0.218928317 | 0.000870776 | 0.0152254555474177 | 0.981811377327862 | 1 | TRUE | FALSE | 1 | Hahn_only | 0.09 | 0.3497 | TRUE | FALSE |
| AC022613.2 | 0.249727852 | 0.034400478 | 0.0816735838050944 | 0.948540060306286 | 1 | TRUE | FALSE | 1 | Hahn_only | | | | FALSE |
| SLC16A5 | 0.478617547 | 0.000019735 | 0.0147025845185031 | 0.982927486686991 | 1 | TRUE | FALSE | 1 | Hahn_only | 0.159 | 0.1549 | TRUE | FALSE |
| MIS18A | 0.622177406 | 4.74422E-17 | 0.0188421137172184 | 0.983060928188052 | 1 | TRUE | FALSE | 1 | Hahn_only | 0.528 | 0.000461 | TRUE | TRUE |
| SLC2A4RG | 0.584435064 | 3.55062E-21 | 0.0074078948663346 | 0.98319582089307 | 1 | TRUE | FALSE | 1 | Hahn_only | 0.925 | 0.00009293 | TRUE | TRUE |
| DCAF12 | -0.216851851 | 0.000016468 | -0.0087999688544278 | 0.98319582089307 | -1 | TRUE | FALSE | 1 | Hahn_only | -0.07 | 0.1969 | TRUE | FALSE |
| CDNF | 0.532592213 | 0.000143799 | 0.0279000850217268 | 0.983078910298663 | 1 | TRUE | FALSE | 1 | Hahn_only | 0.35 | 0.01668 | TRUE | TRUE |
| AC036176.1 | 0.388715426 | 0.001124239 | 0.0274872808499432 | 0.98225043512588 | 1 | TRUE | FALSE | 1 | Hahn_only | 0.434 | 0.00398 | TRUE | TRUE |
| WWC3 | -0.383167836 | 5.9278E-10 | -0.0058183266138841 | 0.983387656423567 | -1 | TRUE | FALSE | 1 | Hahn_only | -0.057 | 0.4763 | TRUE | FALSE |
| RBM7 | 0.147740496 | 0.027730098 | 0.0231423234791266 | 0.955720602834144 | 1 | TRUE | FALSE | 1 | Hahn_only | -0.258 | 0.05163 | FALSE | FALSE |
| FAM98C | 0.594946828 | 1.55127E-20 | 0.0145251443080544 | 0.983560791183456 | 1 | TRUE | FALSE | 1 | Hahn_only | 0.394 | 0.00005746 | TRUE | TRUE |
| ZNF846 | 0.297815876 | 0.00000261947 | 0.0078641173490944 | 0.983560791183456 | 1 | TRUE | FALSE | 1 | Hahn_only | 0.214 | 0.02743 | TRUE | TRUE |
| TGDS | 0.249913981 | 0.0000755293 | 0.0127862389996139 | 0.983560791183456 | 1 | TRUE | FALSE | 1 | Hahn_only | -0.007 | 0.9529 | FALSE | FALSE |
| GFRA3 | 2.131727978 | 2.1621E-16 | 0.0460234479363777 | 0.983801452342026 | 1 | TRUE | FALSE | 1 | Hahn_only | | | | FALSE |
| C20orf96 | 0.473734058 | 0.00000731192 | 0.0193841416339526 | 0.983801452342026 | 1 | TRUE | FALSE | 1 | Hahn_only | 0.516 | 0.00004364 | TRUE | TRUE |
| NCKAP1L | -0.518994334 | 0.019044717 | -0.0331739306116142 | 0.964877650695885 | -1 | TRUE | FALSE | 1 | Hahn_only | -0.114 | 0.6626 | TRUE | FALSE |
| SRP72 | -0.413376069 | 6.34413E-25 | -0.0068741022579612 | 0.984192652576368 | -1 | TRUE | FALSE | 1 | Hahn_only | -0.037 | 0.5128 | TRUE | FALSE |
| GSTM5 | 2.023516213 | 2.82903E-23 | 0.0316339888353384 | 0.984196986191695 | 1 | TRUE | FALSE | 1 | Hahn_only | 2.206 | 0.0000004925 | TRUE | TRUE |
| ZNF584 | -0.350600087 | 3.74954E-10 | -0.0079727276495416 | 0.984196986191695 | -1 | TRUE | FALSE | 1 | Hahn_only | -0.04 | 0.7264 | TRUE | FALSE |

| gene | hahn_logFC | hahn_padj | meyer_logFC | meyer_FDR | direction | sig_hahn | sig_meyer | n_sig_bulk | sig_source | sc_logFC_pseudobulk | sc_adjP_pseudobulk | sc_same_direction | sc_sig_adjP_lt0.05 |
|---|---|---|---|---|---|---|---|---|---|---|---|---|---|
| UNC50 | 0.162831738 | 0.0000192443 | 0.0083484078918544 | 0.984196986191695 | 1 | TRUE | FALSE | 1 | Hahn_only | -0.161 | 0.01274 | FALSE | TRUE |
| TTYH3 | -0.264340722 | 0.003648387 | -0.0190739790224591 | 0.980570005486488 | -1 | TRUE | FALSE | 1 | Hahn_only | -0.057 | 0.7584 | TRUE | FALSE |
| LINC00339 | 0.507707813 | 0.001029747 | 0.0224815087273456 | 0.983560791183456 | 1 | TRUE | FALSE | 1 | Hahn_only | | | | FALSE |
| CSRNP1 | -2.769139798 | 1.96668E-48 | -0.0293401533259727 | 0.984726819171825 | -1 | TRUE | FALSE | 1 | Hahn_only | -1.738 | 0.0000003407 | TRUE | TRUE |
| SOCS3 | -2.660299734 | 6.12067E-31 | -0.0548722161201348 | 0.984726819171825 | -1 | TRUE | FALSE | 1 | Hahn_only | -1.774 | 0.00001086 | TRUE | TRUE |
| PIGA | -0.341589108 | 0.0000216653 | -0.0165129527765569 | 0.984726819171825 | -1 | TRUE | FALSE | 1 | Hahn_only | -0.511 | 0.0000121 | TRUE | TRUE |
| C15orf41 | 0.586098458 | 0.000000347242 | 0.0124601686848085 | 0.984786429446936 | 1 | TRUE | FALSE | 1 | Hahn_only | -0.022 | 0.9147 | FALSE | FALSE |
| PIGP | 0.115516256 | 0.036568568 | 0.0358751007831212 | 0.948254313374507 | 1 | TRUE | FALSE | 1 | Hahn_only | 0.432 | 0.001213 | TRUE | TRUE |
| TM9SF2 | -0.234008784 | 3.71032E-11 | -0.0060760832025291 | 0.985104684540445 | -1 | TRUE | FALSE | 1 | Hahn_only | 0.008 | 0.8818 | FALSE | FALSE |
| TMEM216 | 0.456240484 | 0.00000000806768 | 0.0299746364901196 | 0.985104684540445 | 1 | TRUE | FALSE | 1 | Hahn_only | 0.086 | 0.431 | TRUE | FALSE |
| NPEPL1 | 0.543021656 | 0.00000116865 | 0.0138172460629406 | 0.985104684540445 | 1 | TRUE | FALSE | 1 | Hahn_only | -0.007 | 0.9334 | FALSE | FALSE |
| RSBN1 | -0.259826794 | 0.00000996862 | -0.0052690531400367 | 0.985104684540445 | -1 | TRUE | FALSE | 1 | Hahn_only | -0.094 | 0.03834 | TRUE | TRUE |
| ARHGAP19 | 0.386705786 | 8.69614E-11 | 0.0134956222237083 | 0.98513039519723 | 1 | TRUE | FALSE | 1 | Hahn_only | 0.338 | 0.000976 | TRUE | TRUE |
| AMY2B | 0.874559226 | 6.21749E-10 | 0.0106816654797003 | 0.985278990269675 | 1 | TRUE | FALSE | 1 | Hahn_only | 0.103 | 0.3876 | TRUE | FALSE |
| ELN | -1.444839715 | 6.98544E-17 | -0.029621686484381 | 0.985378149602289 | -1 | TRUE | FALSE | 1 | Hahn_only | -1.406 | 0.000003313 | TRUE | TRUE |
| SKP2 | 0.490304288 | 1.99488E-11 | 0.0103432925869262 | 0.985378149602289 | 1 | TRUE | FALSE | 1 | Hahn_only | 0.35 | 0.000687 | TRUE | TRUE |
| ANXA11 | -0.320881002 | 2.34109E-11 | -0.0044898359613416 | 0.985378149602289 | -1 | TRUE | FALSE | 1 | Hahn_only | -0.323 | 0.000005074 | TRUE | TRUE |
| HELQ | -0.217200257 | 0.000000199822 | -0.0081491772787189 | 0.985378149602289 | -1 | TRUE | FALSE | 1 | Hahn_only | -0.107 | 0.1233 | TRUE | FALSE |
| LIN9 | 0.188155698 | 0.027997361 | 0.0202206429495932 | 0.957457660992741 | 1 | TRUE | FALSE | 1 | Hahn_only | 0.188 | 0.2376 | TRUE | FALSE |
| CUL4B | -0.315841158 | 1.93374E-10 | -0.0055193133721019 | 0.985471863322967 | -1 | TRUE | FALSE | 1 | Hahn_only | -0.085 | 0.3338 | TRUE | FALSE |
| TMEM251 | -0.149354946 | 0.043355807 | -0.0513200272532619 | 0.942122560879145 | -1 | TRUE | FALSE | 1 | Hahn_only | -0.087 | 0.8576 | TRUE | FALSE |
| LHPP | 0.440905966 | 0.0000657245 | 0.0125899038047687 | 0.985471863322967 | 1 | TRUE | FALSE | 1 | Hahn_only | -0.102 | 0.4139 | FALSE | FALSE |
| TUBA3E | -3.225472675 | 3.64903E-53 | -0.0246045810165404 | 0.985631993788865 | -1 | TRUE | FALSE | 1 | Hahn_only | | | | FALSE |
| AC009078.3 | 0.741659614 | 0.000142242 | 0.0141623734778592 | 0.985545455969778 | 1 | TRUE | FALSE | 1 | Hahn_only | | | | FALSE |
| MTCO1P12 | 3.731420763 | 6.58331E-14 | 0.0110803034773084 | 0.985870975764747 | 1 | TRUE | FALSE | 1 | Hahn_only | | | | FALSE |
| G3BP1 | -0.319559354 | 8.74365E-12 | -0.0040759666600827 | 0.985870975764747 | -1 | TRUE | FALSE | 1 | Hahn_only | -0.307 | 0.000001996 | TRUE | TRUE |
| PPIP5K2 | -0.900402588 | 7.82361E-23 | -0.0053882711351341 | 0.985922976127553 | -1 | TRUE | FALSE | 1 | Hahn_only | -0.216 | 0.001429 | TRUE | TRUE |
| SLC25A18 | -2.436321349 | 8.12366E-37 | -0.0228415814196416 | 0.986132713581029 | -1 | TRUE | FALSE | 1 | Hahn_only | -2.108 | 0.00000001324 | TRUE | TRUE |
| KLC2 | -0.506928962 | 2.57377E-15 | -0.0088490595973637 | 0.986132713581029 | -1 | TRUE | FALSE | 1 | Hahn_only | 0.003 | 0.9774 | FALSE | FALSE |
| ALAS1 | -0.188626687 | 0.007100611 | -0.011436728651227 | 0.979035451154194 | -1 | TRUE | FALSE | 1 | Hahn_only | -0.101 | 0.3384 | TRUE | FALSE |
| NPC2 | -0.224469534 | 0.000247662 | -0.010811045950617 | 0.985897156764315 | -1 | TRUE | FALSE | 1 | Hahn_only | -0.308 | 0.1774 | TRUE | FALSE |
| QKI | -0.227294466 | 0.0000343503 | -0.0040605319105488 | 0.986132713581029 | -1 | TRUE | FALSE | 1 | Hahn_only | -0.279 | 0.005075 | TRUE | TRUE |
| AAR2 | -0.143931268 | 0.000403815 | -0.0065216294567644 | 0.985877362188645 | -1 | TRUE | FALSE | 1 | Hahn_only | -0.087 | 0.1436 | TRUE | FALSE |
| COL14A1 | 0.977649836 | 0.000000601191 | 0.0236173814325088 | 0.986421781900107 | 1 | TRUE | FALSE | 1 | Hahn_only | 1.509 | 0.000002295 | TRUE | TRUE |
| PTS | -0.179637847 | 0.003320448 | -0.0129765533038027 | 0.98319582089307 | -1 | TRUE | FALSE | 1 | Hahn_only | -0.315 | 0.0007498 | TRUE | TRUE |
| COL27A1 | 0.334029053 | 0.007820351 | 0.0113329845236218 | 0.978836773812129 | 1 | TRUE | FALSE | 1 | Hahn_only | -0.007 | 0.9672 | FALSE | FALSE |
| TKFC | 0.330826075 | 0.000000379532 | 0.0088143115376087 | 0.986676946016662 | 1 | TRUE | FALSE | 1 | Hahn_only | 0.202 | 0.2821 | TRUE | FALSE |
| SPON1 | -0.892844697 | 0.0000182931 | -0.0283554130189288 | 0.986676946016662 | -1 | TRUE | FALSE | 1 | Hahn_only | -1.065 | 0.0002386 | TRUE | TRUE |
| COPS3 | -0.25038217 | 8.65086E-10 | -0.0049007983443056 | 0.986920659462285 | -1 | TRUE | FALSE | 1 | Hahn_only | -0.288 | 0.00003819 | TRUE | TRUE |
| BRD7 | 0.108292017 | 0.001718859 | 0.0047234651146345 | 0.985278990269675 | 1 | TRUE | FALSE | 1 | Hahn_only | 0.053 | 0.279 | TRUE | FALSE |
| ALDH1A3 | -0.466084774 | 0.034444451 | -0.0824795282903911 | 0.952735346771326 | -1 | TRUE | FALSE | 1 | Hahn_only | 0.107 | 0.7755 | FALSE | FALSE |
| RALGAPA2 | -0.67183612 | 2.8822E-21 | -0.0053906107586674 | 0.98723141935636 | -1 | TRUE | FALSE | 1 | Hahn_only | 0.275 | 0.07818 | FALSE | FALSE |
| ZNF397 | 0.129995265 | 0.001932207 | 0.0055759468934285 | 0.985378149602289 | 1 | TRUE | FALSE | 1 | Hahn_only | 0.152 | 0.005942 | TRUE | TRUE |
| EMC1 | -0.14016641 | 0.008462203 | -0.0078420447023078 | 0.978937202108193 | -1 | TRUE | FALSE | 1 | Hahn_only | -0.058 | 0.3781 | TRUE | FALSE |
| RMND5A | -0.25789164 | 0.000730859 | -0.0048998483198575 | 0.98668197016714 | -1 | TRUE | FALSE | 1 | Hahn_only | -0.009 | 0.9477 | TRUE | FALSE |
| AC090198.1 | -0.559080661 | 5.35719E-14 | -0.0131361661987626 | 0.987452032323612 | -1 | TRUE | FALSE | 1 | Hahn_only | 0.11 | 0.4698 | FALSE | FALSE |
| MAN2A1 | -0.39606936 | 0.00000000641863 | -0.0073443375652729 | 0.987465878994292 | -1 | TRUE | FALSE | 1 | Hahn_only | -0.054 | 0.7233 | TRUE | FALSE |
| NGDN | -0.245616612 | 0.0000000121508 | -0.005955740503001 | 0.987465878994292 | -1 | TRUE | FALSE | 1 | Hahn_only | 0.071 | 0.3922 | FALSE | FALSE |
| CASP9 | 0.344951405 | 0.00000382013 | 0.0097610657836248 | 0.987492924773057 | 1 | TRUE | FALSE | 1 | Hahn_only | 0.171 | 0.2449 | TRUE | FALSE |
| PSMD3 | -0.193030766 | 0.00000307488 | -0.0049810954008828 | 0.987514125336169 | -1 | TRUE | FALSE | 1 | Hahn_only | -0.1 | 0.197 | TRUE | FALSE |
| TMEM189 | -0.586003789 | 8.69629E-16 | -0.007879678072207 | 0.98752178609239 | -1 | TRUE | FALSE | 1 | Hahn_only | -0.09 | 0.3138 | TRUE | FALSE |
| UBE2O | -0.152909372 | 0.030395044 | -0.0163716640692868 | 0.957173108843344 | -1 | TRUE | FALSE | 1 | Hahn_only | 0.058 | 0.6514 | FALSE | FALSE |
| TXNDC11 | -0.418759112 | 2.72047E-27 | -0.0048479710740438 | 0.987605759100319 | -1 | TRUE | FALSE | 1 | Hahn_only | -0.17 | 0.0003176 | TRUE | TRUE |
| SERTAD3 | -0.276678914 | 0.0000538412 | -0.0139499944591481 | 0.987605759100319 | -1 | TRUE | FALSE | 1 | Hahn_only | -0.891 | 0.003601 | TRUE | TRUE |
| NDUFA4 | 0.243114955 | 0.0000596739 | 0.0055453396102844 | 0.987605759100319 | 1 | TRUE | FALSE | 1 | Hahn_only | 0.115 | 0.7505 | TRUE | FALSE |
| SNCA | 0.873744211 | 0.0000849574 | 0.0238805866182611 | 0.987605759100319 | 1 | TRUE | FALSE | 1 | Hahn_only | 0.144 | 0.5504 | TRUE | FALSE |

| gene | hahn_logFC | hahn_padj | meyer_logFC | meyer_FDR | direction | sig_hahn | sig_meyer | n_sig_bulk | sig_source | sc_logFC_pseudobulk | sc_adjP_pseudobulk | sc_same_direction | sc_sig_adjP_lt0.05 |
|---|---|---|---|---|---|---|---|---|---|---|---|---|---|
| NR5A2 | -0.430030455 | 0.022418364 | -0.0411704004248777 | 0.965286012311446 | -1 | TRUE | FALSE | 1 | Hahn_only | 0.612 | 0.02927 | FALSE | TRUE |
| EIF4A1P10 | -0.726892725 | 7.99565E-15 | -0.0310915627747887 | 0.987800416740881 | -1 | TRUE | FALSE | 1 | Hahn_only | | | | FALSE |
| BIN1 | 0.532047919 | 0.00000930316 | 0.00992543330974 | 0.987801671669469 | 1 | TRUE | FALSE | 1 | Hahn_only | 0.128 | 0.3006 | TRUE | FALSE |
| AL109955.1 | 0.582788606 | 0.000114679 | 0.0166226531319724 | 0.987709049811154 | 1 | TRUE | FALSE | 1 | Hahn_only | 0.558 | 0.01015 | TRUE | TRUE |
| SLC9A6 | -0.373233466 | 1.22349E-15 | -0.0056091754662812 | 0.987967637301343 | -1 | TRUE | FALSE | 1 | Hahn_only | 0 | 0.9997 | FALSE | FALSE |
| PAXIP1 | 0.150211427 | 0.005726785 | 0.0088275226198877 | 0.982540654078242 | 1 | TRUE | FALSE | 1 | Hahn_only | 0.131 | 0.043 | TRUE | TRUE |
| NDEL1 | -0.134105595 | 0.006903394 | -0.0076150840927656 | 0.981463028522703 | -1 | TRUE | FALSE | 1 | Hahn_only | -0.153 | 0.009527 | TRUE | TRUE |
| NTPCR | 0.167980219 | 0.001022438 | 0.009274934424147 | 0.987389825573361 | 1 | TRUE | FALSE | 1 | Hahn_only | 0.09 | 0.2002 | TRUE | FALSE |
| DHX38 | -0.323929295 | 1.64848E-11 | -0.0030399252867846 | 0.988435687129312 | -1 | TRUE | FALSE | 1 | Hahn_only | -0.32 | 0.0000004556 | TRUE | TRUE |
| MED22 | 0.276059154 | 0.00000000110371 | 0.0076122601868697 | 0.988435687129312 | 1 | TRUE | FALSE | 1 | Hahn_only | 0.193 | 0.07937 | TRUE | FALSE |
| LAMC1 | -0.395398959 | 0.00000000364764 | -0.0041078473160189 | 0.988435687129312 | -1 | TRUE | FALSE | 1 | Hahn_only | -0.246 | 0.06593 | TRUE | FALSE |
| PARP12 | 0.415824394 | 0.000000680234 | 0.0095912462746323 | 0.988435687129312 | 1 | TRUE | FALSE | 1 | Hahn_only | 0.417 | 0.0002549 | TRUE | TRUE |
| PHLDA3 | -0.308964899 | 0.002138152 | -0.0144228666149233 | 0.986421781900107 | -1 | TRUE | FALSE | 1 | Hahn_only | 0.358 | 0.3051 | FALSE | FALSE |
| HNRNPM | -0.109907632 | 0.023008685 | -0.0100071545260853 | 0.965585134288537 | -1 | TRUE | FALSE | 1 | Hahn_only | -0.069 | 0.04854 | TRUE | TRUE |
| FBXL5 | -0.233206416 | 0.000138454 | -0.0038876324728979 | 0.988463162992898 | -1 | TRUE | FALSE | 1 | Hahn_only | -0.054 | 0.354 | TRUE | FALSE |
| UBE2QL1 | -0.279327001 | 0.003840647 | -0.0085768217168428 | 0.984786429446936 | -1 | TRUE | FALSE | 1 | Hahn_only | -0.011 | 0.9706 | TRUE | FALSE |
| THUMPD1 | 0.109117258 | 0.006186363 | 0.0067685855068751 | 0.982540654078242 | 1 | TRUE | FALSE | 1 | Hahn_only | -1.273 | 0.000004131 | FALSE | TRUE |
| AZIN2 | 0.811887257 | 1.32445E-10 | 0.0160206504262928 | 0.988848870139068 | 1 | TRUE | FALSE | 1 | Hahn_only | 0.553 | 0.04783 | TRUE | TRUE |
| PTPN5 | -0.786798797 | 0.002288944 | -0.0311312159894059 | 0.986676946016662 | -1 | TRUE | FALSE | 1 | Hahn_only | -0.831 | 0.007107 | TRUE | TRUE |
| GBA | -0.142120946 | 0.032552523 | -0.0313613175044877 | 0.956453347065059 | -1 | TRUE | FALSE | 1 | Hahn_only | 0.349 | 0.02991 | FALSE | TRUE |
| AFF3 | 0.365158228 | 0.008331876 | 0.0099565752049364 | 0.980696142181787 | 1 | TRUE | FALSE | 1 | Hahn_only | 0.839 | 0.00001568 | TRUE | TRUE |
| ZNF711 | 0.807808687 | 0.001552493 | 0.0174569893862962 | 0.987605759100319 | 1 | TRUE | FALSE | 1 | Hahn_only | 1.182 | 0.0004127 | TRUE | TRUE |
| RREB1 | -0.162845491 | 0.017604398 | -0.0083670120604837 | 0.971585681600664 | -1 | TRUE | FALSE | 1 | Hahn_only | -0.059 | 0.3059 | TRUE | FALSE |
| CFAP36 | -0.156909163 | 0.001846698 | -0.0048829859140465 | 0.98742132171075 | -1 | TRUE | FALSE | 1 | Hahn_only | -0.044 | 0.4365 | TRUE | FALSE |
| NARS2 | 0.148930721 | 0.0434601 | 0.0336179905513599 | 0.945846356002307 | 1 | TRUE | FALSE | 1 | Hahn_only | 0.297 | 0.0000634 | TRUE | TRUE |
| UBR2 | -0.150433288 | 0.001865052 | -0.0034363269107694 | 0.987465878994292 | -1 | TRUE | FALSE | 1 | Hahn_only | 0.031 | 0.4838 | FALSE | FALSE |
| TMEM147-AS1 | 0.843395317 | 1.73791E-12 | 0.0077916843996506 | 0.989349023779433 | 1 | TRUE | FALSE | 1 | Hahn_only | -0.052 | 0.7694 | FALSE | FALSE |
| TMEM25 | 0.374303207 | 0.0000000101356 | 0.0094013217901342 | 0.989349023779433 | 1 | TRUE | FALSE | 1 | Hahn_only | 0.204 | 0.07223 | TRUE | FALSE |
| SEC22C | -0.417570612 | 4.19443E-33 | -0.0038916038559875 | 0.989415685908133 | -1 | TRUE | FALSE | 1 | Hahn_only | -0.317 | 0.00000895 | TRUE | TRUE |
| PARP4 | -0.156199149 | 0.005754295 | -0.0059237876971222 | 0.983709269133194 | -1 | TRUE | FALSE | 1 | Hahn_only | 0.109 | 0.1828 | FALSE | FALSE |
| COX6A1 | -0.368595275 | 0.001057078 | -0.0124579418527535 | 0.988435687129312 | -1 | TRUE | FALSE | 1 | Hahn_only | | | | FALSE |
| CACNB3 | 0.295298407 | 0.006873354 | 0.0170540189192932 | 0.98266140241851 | 1 | TRUE | FALSE | 1 | Hahn_only | 0.148 | 0.4607 | TRUE | FALSE |
| SNN | -0.490536293 | 0.000000885855 | -0.0088996445397413 | 0.989657780782688 | -1 | TRUE | FALSE | 1 | Hahn_only | | | | FALSE |
| EIF1AD | -0.182307512 | 0.0000124047 | -0.0050957483878443 | 0.989719271206431 | -1 | TRUE | FALSE | 1 | Hahn_only | -0.203 | 0.1145 | TRUE | FALSE |
| HMG20B | -0.11723846 | 0.023469557 | -0.0187396479970129 | 0.966384699246513 | -1 | TRUE | FALSE | 1 | Hahn_only | -0.051 | 0.6992 | TRUE | FALSE |
| SERINC5 | 0.372467789 | 0.00000157486 | 0.0052189708854535 | 0.989886738618627 | 1 | TRUE | FALSE | 1 | Hahn_only | 0.374 | 0.00004651 | TRUE | TRUE |
| NSA2 | 0.259038455 | 0.033234175 | 0.0272864726455537 | 0.956702094328979 | 1 | TRUE | FALSE | 1 | Hahn_only | -0.181 | 0.01956 | FALSE | TRUE |
| ZBTB7B | -0.602506894 | 9.58163E-22 | -0.0051044960977853 | 0.989964467036173 | -1 | TRUE | FALSE | 1 | Hahn_only | -0.389 | 0.002059 | TRUE | TRUE |
| STK38 | 0.170219656 | 0.023801874 | 0.0126182624286409 | 0.966163941983689 | 1 | TRUE | FALSE | 1 | Hahn_only | 0.061 | 0.4988 | TRUE | FALSE |
| CASP6 | 0.305562429 | 0.0000242126 | 0.0132774636799947 | 0.989964467036173 | 1 | TRUE | FALSE | 1 | Hahn_only | -0.004 | 0.9758 | FALSE | FALSE |
| MIIP | -0.203177465 | 0.024931966 | -0.0314354457445579 | 0.965273402599777 | -1 | TRUE | FALSE | 1 | Hahn_only | -0.356 | 0.01529 | TRUE | TRUE |
| SMG1 | -0.379853714 | 0.000000195943 | -0.0026136857894072 | 0.9903093466409 | -1 | TRUE | FALSE | 1 | Hahn_only | -0.237 | 0.002101 | TRUE | TRUE |
| CEPT1 | 0.258542042 | 0.000000953408 | 0.0050314361799305 | 0.9903093466409 | 1 | TRUE | FALSE | 1 | Hahn_only | 0.059 | 0.3895 | TRUE | FALSE |
| CHM | -0.26047999 | 0.0000106641 | -0.0039606589375502 | 0.9903093466409 | -1 | TRUE | FALSE | 1 | Hahn_only | 0.15 | 0.001245 | FALSE | TRUE |
| LIX1L | -0.180912849 | 0.0000312003 | -0.0043113081115166 | 0.9903093466409 | -1 | TRUE | FALSE | 1 | Hahn_only | -0.102 | 0.3645 | TRUE | FALSE |
| TMEM53 | -0.297139471 | 0.0000415156 | -0.0085152859583295 | 0.9903093466409 | -1 | TRUE | FALSE | 1 | Hahn_only | -0.251 | 0.01493 | TRUE | TRUE |
| ZNF202 | 0.174959389 | 0.004405334 | 0.0082393029860822 | 0.986132713581029 | 1 | TRUE | FALSE | 1 | Hahn_only | -0.003 | 0.9821 | FALSE | FALSE |
| ZNF140 | 0.18366406 | 0.0000281347 | 0.006642191650816 | 0.990626914485396 | 1 | TRUE | FALSE | 1 | Hahn_only | 0.084 | 0.2021 | TRUE | FALSE |
| TNKS2 | -0.114322341 | 0.013097542 | -0.0076226434027945 | 0.977560254289539 | -1 | TRUE | FALSE | 1 | Hahn_only | -0.023 | 0.6095 | TRUE | FALSE |
| NOD1 | 0.177990135 | 0.042336213 | 0.0281064973736361 | 0.948540060306286 | 1 | TRUE | FALSE | 1 | Hahn_only | 0.021 | 0.882 | TRUE | FALSE |
| ENPP2 | 0.538041611 | 0.002469667 | 0.0147035547967579 | 0.988435687129312 | 1 | TRUE | FALSE | 1 | Hahn_only | 1.458 | 0.00001221 | TRUE | TRUE |
| FLT1 | -0.766675092 | 1.91872E-16 | -0.0064913592677849 | 0.991085716678492 | -1 | TRUE | FALSE | 1 | Hahn_only | -0.208 | 0.3547 | TRUE | FALSE |
| EIF2AK4 | -0.42615526 | 1.69162E-15 | -0.0034114830871517 | 0.991085716678492 | -1 | TRUE | FALSE | 1 | Hahn_only | 0.049 | 0.2658 | FALSE | FALSE |
| MTMR3 | -0.138813072 | 0.005798811 | -0.0053932483284746 | 0.985378149602289 | -1 | TRUE | FALSE | 1 | Hahn_only | -0.073 | 0.07651 | TRUE | FALSE |
| RYR2 | -0.266727864 | 0.01442089 | -0.0139243937167069 | 0.976963449428716 | -1 | TRUE | FALSE | 1 | Hahn_only | -0.386 | 0.04072 | TRUE | TRUE |
| RBMXL1 | -0.31316591 | 0.00000000502828 | -0.0042080798068276 | 0.991518103908288 | -1 | TRUE | FALSE | 1 | Hahn_only | | | | FALSE |

| gene | hahn_logFC | hahn_padj | meyer_logFC | meyer_FDR | direction | sig_hahn | sig_meyer | n_sig_bulk | sig_source | sc_logFC_pseudobulk | sc_adjP_pseudobulk | sc_same_direction | sc_sig_adjP_lt0.05 |
|---|---|---|---|---|---|---|---|---|---|---|---|---|---|
| HNRNPUL2 | -0.124730122 | 0.004880192 | -0.0058621474311598 | 0.98668197016714 | -1 | TRUE | FALSE | 1 | Hahn_only | -0.153 | 0.02249 | TRUE | TRUE |
| PCTP | 0.141286583 | 0.023290863 | 0.0140271893430458 | 0.968272196194987 | 1 | TRUE | FALSE | 1 | Hahn_only | -0.146 | 0.1081 | FALSE | FALSE |
| STAG3L5P | 0.515571162 | 0.001910475 | 0.0103703411845752 | 0.989666928578489 | 1 | TRUE | FALSE | 1 | Hahn_only | | | | FALSE |
| PHYH | 0.193501932 | 0.00407114 | 0.0078574120746997 | 0.987605759100319 | 1 | TRUE | FALSE | 1 | Hahn_only | -0.06 | 0.6208 | FALSE | FALSE |
| ZNF48 | -0.384109753 | 0.000000013744 | -0.006360717788962 | 0.991709338287075 | -1 | TRUE | FALSE | 1 | Hahn_only | 0.511 | 0.00034 | FALSE | TRUE |
| SLX4 | 0.384373653 | 0.0000012606 | 0.0056293850314455 | 0.991709338287075 | 1 | TRUE | FALSE | 1 | Hahn_only | 0.19 | 0.06975 | TRUE | FALSE |
| E2F8 | -0.629839417 | 0.000122437 | -0.0147625105454015 | 0.991618531348935 | -1 | TRUE | FALSE | 1 | Hahn_only | 0.025 | 0.9445 | FALSE | FALSE |
| SESTD1 | -0.515629634 | 2.20447E-22 | -0.0032020073951716 | 0.99186761609445 | -1 | TRUE | FALSE | 1 | Hahn_only | -0.678 | 0.00001666 | TRUE | TRUE |
| ITGAE | 0.283452852 | 0.000131453 | 0.0080834375411826 | 0.99186761609445 | 1 | TRUE | FALSE | 1 | Hahn_only | -0.034 | 0.6388 | FALSE | FALSE |
| NUDCD1 | -0.30978601 | 0.000000176355 | -0.0047271907611276 | 0.992045562719616 | -1 | TRUE | FALSE | 1 | Hahn_only | -0.147 | 0.08435 | TRUE | FALSE |
| HNRNPF | -0.372526347 | 1.52322E-15 | -0.0025222981288422 | 0.99209967577 | -1 | TRUE | FALSE | 1 | Hahn_only | -0.404 | 0.000002152 | TRUE | TRUE |
| GTPBP1 | -0.100553819 | 0.026394337 | -0.0135563472073998 | 0.965789202275161 | -1 | TRUE | FALSE | 1 | Hahn_only | -0.183 | 0.009563 | TRUE | TRUE |
| SELENOK | -0.350671645 | 0.0000000385314 | -0.0045174060813252 | 0.99223535820991 | -1 | TRUE | FALSE | 1 | Hahn_only | | | | FALSE |
| CCDC159 | 0.616778878 | 1.46079E-19 | 0.004449706454116 | 0.99234606394015 | 1 | TRUE | FALSE | 1 | Hahn_only | 0.124 | 0.1521 | TRUE | FALSE |
| PRKAR2A | -0.339751113 | 4.27093E-11 | -0.0024833483358188 | 0.99234606394015 | -1 | TRUE | FALSE | 1 | Hahn_only | -0.213 | 0.00005128 | TRUE | TRUE |
| IL32 | 0.476875777 | 0.006861133 | 0.0135294972968512 | 0.985545455969778 | 1 | TRUE | FALSE | 1 | Hahn_only | 0.88 | 0.006209 | TRUE | TRUE |
| KDM5B | -0.139500251 | 0.010940823 | -0.0086092048191453 | 0.981509733904916 | -1 | TRUE | FALSE | 1 | Hahn_only | -0.016 | 0.806 | TRUE | FALSE |
| ZFPL1 | 0.191140871 | 0.002495735 | 0.0069560121406034 | 0.989964467036173 | 1 | TRUE | FALSE | 1 | Hahn_only | 0.059 | 0.8222 | TRUE | FALSE |
| ZDHHC9 | -0.660930937 | 3.33929E-13 | -0.0056533751814514 | 0.992645527883967 | -1 | TRUE | FALSE | 1 | Hahn_only | -0.592 | 0.00004623 | TRUE | TRUE |
| RHOA | -0.362679276 | 3.89006E-17 | -0.0028838835384941 | 0.992705428687074 | -1 | TRUE | FALSE | 1 | Hahn_only | -0.272 | 0.001394 | TRUE | TRUE |
| KRBOX4 | 0.513690343 | 4.70188E-21 | 0.005355830488593 | 0.992843244866307 | 1 | TRUE | FALSE | 1 | Hahn_only | 0.269 | 0.00005036 | TRUE | TRUE |
| ARL4C | -1.145614087 | 0.0000000269713 | -0.0134400647555847 | 0.992843244866307 | -1 | TRUE | FALSE | 1 | Hahn_only | 0.455 | 0.2889 | FALSE | FALSE |
| MUTYH | 0.609642659 | 9.36453E-15 | 0.0058448573603358 | 0.993025793925022 | 1 | TRUE | FALSE | 1 | Hahn_only | 0.028 | 0.7479 | TRUE | FALSE |
| EIF4E2 | -0.325519227 | 0.0000000570238 | -0.0043943382086713 | 0.9933431971382 | -1 | TRUE | FALSE | 1 | Hahn_only | -0.081 | 0.605 | TRUE | FALSE |
| TNNT3 | 1.204359125 | 0.00000138313 | 0.0143799962185688 | 0.993344182530535 | 1 | TRUE | FALSE | 1 | Hahn_only | 0.952 | 0.001796 | TRUE | TRUE |
| CD74 | 0.500529781 | 0.0000570521 | 0.0040727660435655 | 0.993294337794008 | 1 | TRUE | FALSE | 1 | Hahn_only | 0.65 | 0.007597 | TRUE | TRUE |
| ITGA5 | -1.013480578 | 3.41384E-19 | -0.005394594256911 | 0.993472812325147 | -1 | TRUE | FALSE | 1 | Hahn_only | -1.03 | 2.785E-11 | TRUE | TRUE |
| FBXO45 | -0.494668103 | 1.27292E-14 | -0.0046103580129573 | 0.993472812325147 | -1 | TRUE | FALSE | 1 | Hahn_only | 0.101 | 0.4703 | FALSE | FALSE |
| TICAM1 | -0.49419962 | 1.82096E-11 | -0.0047593694676721 | 0.993472812325147 | -1 | TRUE | FALSE | 1 | Hahn_only | -0.051 | 0.6686 | TRUE | FALSE |
| NSD1 | -0.330779536 | 0.0000000930426 | -0.0020556395392922 | 0.993472812325147 | -1 | TRUE | FALSE | 1 | Hahn_only | 0.2 | 0.000017 | FALSE | TRUE |
| MRPS23 | -0.282320127 | 0.00000155632 | -0.002410760505827 | 0.993472812325147 | -1 | TRUE | FALSE | 1 | Hahn_only | -0.463 | 0.004202 | TRUE | TRUE |
| HTT | -0.229716592 | 0.0000204063 | -0.002261017110405 | 0.993472812325147 | -1 | TRUE | FALSE | 1 | Hahn_only | 0.142 | 0.001076 | FALSE | TRUE |
| CETN3 | 0.568212993 | 1.73439E-15 | 0.0032210248352292 | 0.993521867540511 | 1 | TRUE | FALSE | 1 | Hahn_only | 0.621 | 0.000003733 | TRUE | TRUE |
| SPOP | -0.096818568 | 0.004472407 | -0.003290761691779 | 0.9890800044035 | -1 | TRUE | FALSE | 1 | Hahn_only | -0.074 | 0.2411 | TRUE | FALSE |
| AP2A1 | -0.392467593 | 2.21532E-16 | -0.0028931808473301 | 0.993598637533995 | -1 | TRUE | FALSE | 1 | Hahn_only | -0.454 | 6.609E-10 | TRUE | TRUE |
| COQ4 | 0.605242244 | 3.74016E-23 | 0.0040303274241454 | 0.993664406472036 | 1 | TRUE | FALSE | 1 | Hahn_only | 0.155 | 0.04787 | TRUE | TRUE |
| GPX8 | 0.925817453 | 3.60075E-12 | 0.0093383924163417 | 0.993664406472036 | 1 | TRUE | FALSE | 1 | Hahn_only | 0.574 | 0.08029 | TRUE | FALSE |
| KLF7 | -0.616191675 | 1.24981E-23 | -0.0035134838062956 | 0.993911001358687 | -1 | TRUE | FALSE | 1 | Hahn_only | -0.271 | 0.004868 | TRUE | TRUE |
| HEYL | -1.394678635 | 2.41779E-28 | -0.0070130450785724 | 0.993915131143468 | -1 | TRUE | FALSE | 1 | Hahn_only | -0.705 | 0.002113 | TRUE | TRUE |
| INTS8 | -0.302458035 | 0.0000114891 | -0.0031393631140282 | 0.993911001358687 | -1 | TRUE | FALSE | 1 | Hahn_only | 0.211 | 0.00006946 | FALSE | TRUE |
| TUBB4B | -0.492204577 | 0.0000308652 | -0.005434221815425 | 0.993911001358687 | -1 | TRUE | FALSE | 1 | Hahn_only | -1.225 | 0.00001102 | TRUE | TRUE |
| LAMTOR4 | 0.230179182 | 0.0000492342 | 0.0033649578864729 | 0.993911001358687 | 1 | TRUE | FALSE | 1 | Hahn_only | -0.045 | 0.7383 | FALSE | FALSE |
| ASAP3 | -0.284939437 | 0.0000261992 | -0.003404955376473 | 0.99399756181179 | -1 | TRUE | FALSE | 1 | Hahn_only | -0.286 | 0.001959 | TRUE | TRUE |
| OSGIN2 | -0.374152821 | 0.000000430383 | -0.0039309012530039 | 0.994034009472785 | -1 | TRUE | FALSE | 1 | Hahn_only | -0.047 | 0.624 | TRUE | FALSE |
| GUCY1A2 | -1.0383102 | 3.97856E-15 | -0.0047104332727184 | 0.994097179594356 | -1 | TRUE | FALSE | 1 | Hahn_only | -0.411 | 0.05104 | TRUE | FALSE |
| CEP120 | -0.281124419 | 0.0000000289654 | -0.0024173080047073 | 0.994097179594356 | -1 | TRUE | FALSE | 1 | Hahn_only | 0.268 | 0.00003966 | FALSE | TRUE |
| TOB1-AS1 | 0.440562265 | 0.0000207147 | 0.0085488530660154 | 0.994097179594356 | 1 | TRUE | FALSE | 1 | Hahn_only | 0.271 | 0.311 | TRUE | FALSE |
| UTP14A | -0.19717947 | 0.000367116 | -0.0036771591135399 | 0.993795209529854 | -1 | TRUE | FALSE | 1 | Hahn_only | -0.227 | 0.01182 | TRUE | TRUE |
| DMTF1 | 0.297385893 | 0.0002179 | 0.002056494573543 | 0.99399756181179 | 1 | TRUE | FALSE | 1 | Hahn_only | 0.248 | 0.000009462 | TRUE | TRUE |
| RRS1 | -0.509687162 | 3.20216E-12 | -0.0040690963812768 | 0.99433881596518 | -1 | TRUE | FALSE | 1 | Hahn_only | -0.771 | 0.000783 | TRUE | TRUE |
| REP15 | -0.269154141 | 0.008534286 | -0.0187762989111819 | 0.985870975764747 | -1 | TRUE | FALSE | 1 | Hahn_only | 0.334 | 0.01367 | FALSE | TRUE |
| GALE | 0.261730197 | 0.001373173 | 0.0088102385053825 | 0.993207709291167 | 1 | TRUE | FALSE | 1 | Hahn_only | 0.208 | 0.07485 | TRUE | FALSE |
| HLA-DOA | 0.514701816 | 0.034752247 | 0.04741901431369 | 0.95994129919603 | 1 | TRUE | FALSE | 1 | Hahn_only | | | | FALSE |
| MAP4K5 | -0.214407217 | 0.000000453985 | -0.0025554309371822 | 0.994693481070601 | -1 | TRUE | FALSE | 1 | Hahn_only | 0.204 | 0.002988 | FALSE | TRUE |
| INTS9 | 0.104963376 | 0.011968529 | 0.0089614691205606 | 0.982757959087728 | 1 | TRUE | FALSE | 1 | Hahn_only | 0.058 | 0.3971 | TRUE | FALSE |
| MYO5A | -0.263726636 | 0.001391574 | -0.0029447586873019 | 0.993472812325147 | -1 | TRUE | FALSE | 1 | Hahn_only | 0.101 | 0.3533 | FALSE | FALSE |

| gene | hahn_logFC | hahn_padj | meyer_logFC | meyer_FDR | direction | sig_hahn | sig_meyer | n_sig_bulk | sig_source | sc_logFC_pseudobulk | sc_adjP_pseudobulk | sc_same_direction | sc_sig_adjP_lt0.05 |
|---|---|---|---|---|---|---|---|---|---|---|---|---|---|
| DHX58 | 0.677711459 | 0.0000000238514 | 0.0057596155642743 | 0.994870925007527 | 1 | TRUE | FALSE | 1 | Hahn_only | 0.582 | 0.008439 | TRUE | TRUE |
| RNF157 | -0.519703001 | 0.001474856 | -0.0101242538945944 | 0.993472812325147 | -1 | TRUE | FALSE | 1 | Hahn_only | -0.411 | 0.01395 | TRUE | TRUE |
| ZNF224 | 0.176457904 | 0.034011847 | 0.0149032814810995 | 0.961477427359619 | 1 | TRUE | FALSE | 1 | Hahn_only | -0.084 | 0.2248 | FALSE | FALSE |
| NAXD | 0.107428728 | 0.020103392 | 0.0107014327964644 | 0.975385964065122 | 1 | TRUE | FALSE | 1 | Hahn_only | -0.245 | 0.0001751 | FALSE | TRUE |
| WDR35 | -0.187074761 | 0.007100611 | -0.0060063068064375 | 0.988435687129312 | -1 | TRUE | FALSE | 1 | Hahn_only | -0.036 | 0.6311 | TRUE | FALSE |
| ATP6V0A2 | -0.372835754 | 1.52588E-18 | -0.0020504604780933 | 0.99561390362 | -1 | TRUE | FALSE | 1 | Hahn_only | -0.24 | 0.000374 | TRUE | TRUE |
| MAVS | -0.565900425 | 1.01182E-22 | -0.001615601924757 | 0.99561390362 | -1 | TRUE | FALSE | 1 | Hahn_only | -0.249 | 0.000001132 | TRUE | TRUE |
| OCRL | -0.557951198 | 1.0882E-33 | -0.001958855775815 | 0.99561390362 | -1 | TRUE | FALSE | 1 | Hahn_only | -0.346 | 0.000009462 | TRUE | TRUE |
| OGN | 2.043502612 | 8.80409E-20 | 0.0076231292246203 | 0.99561390362 | 1 | TRUE | FALSE | 1 | Hahn_only | 0.861 | 0.000402 | TRUE | TRUE |
| DNAJB12 | -0.300377699 | 4.86928E-16 | -0.0014332412742417 | 0.99561390362 | -1 | TRUE | FALSE | 1 | Hahn_only | -0.295 | 0.000009687 | TRUE | TRUE |
| ZNF813 | -0.485878145 | 0.00000001097 | -0.0041793688146921 | 0.99561390362 | -1 | TRUE | FALSE | 1 | Hahn_only | -0.145 | 0.1585 | TRUE | FALSE |
| SLC38A6 | 0.45298325 | 0.0000778317 | 0.0047077778902373 | 0.99559495540435 | 1 | TRUE | FALSE | 1 | Hahn_only | 0.267 | 0.004187 | TRUE | TRUE |
| DEGS1 | -0.467234874 | 3.65653E-19 | -0.0028035244902646 | 0.995870638091197 | -1 | TRUE | FALSE | 1 | Hahn_only | -0.235 | 0.004382 | TRUE | TRUE |
| ADAM17 | -0.306782242 | 2.66406E-11 | -0.0024652552515201 | 0.995870638091197 | -1 | TRUE | FALSE | 1 | Hahn_only | -0.345 | 0.0000009655 | TRUE | TRUE |
| DOK5 | 0.815684112 | 0.00000267958 | 0.0081182778680926 | 0.995870638091197 | 1 | TRUE | FALSE | 1 | Hahn_only | 0.971 | 0.0000001728 | TRUE | TRUE |
| ARHGAP17 | -0.259961781 | 0.00000562109 | -0.0018799207842969 | 0.995870638091197 | -1 | TRUE | FALSE | 1 | Hahn_only | -0.158 | 0.01172 | TRUE | TRUE |
| MARK1 | -0.230485407 | 0.0000136776 | -0.0017153594357893 | 0.995870638091197 | -1 | TRUE | FALSE | 1 | Hahn_only | -0.176 | 0.03442 | TRUE | TRUE |
| EPS15L1 | -0.595001325 | 3.63327E-22 | -0.0014672848840025 | 0.995892898454247 | -1 | TRUE | FALSE | 1 | Hahn_only | -0.319 | 0.0004892 | TRUE | TRUE |
| GPNMB | -0.618864697 | 0.000219646 | -0.0044215218443206 | 0.995870638091197 | -1 | TRUE | FALSE | 1 | Hahn_only | 0.063 | 0.8151 | FALSE | FALSE |
| FAM189B | -0.20514591 | 0.002096468 | -0.0050127674387474 | 0.99399756181179 | -1 | TRUE | FALSE | 1 | Hahn_only | 0.132 | 0.3353 | FALSE | FALSE |
| ADH1C | -0.872400258 | 0.000282061 | -0.0100660041539642 | 0.995930712035131 | -1 | TRUE | FALSE | 1 | Hahn_only | | | | FALSE |
| ATF3 | -2.143459145 | 4.60699E-10 | -0.010934358873969 | 0.996239732678799 | -1 | TRUE | FALSE | 1 | Hahn_only | -0.229 | 0.7315 | TRUE | FALSE |
| IMPDH1 | -0.363885028 | 0.00000535248 | -0.0027940010681506 | 0.996239732678799 | -1 | TRUE | FALSE | 1 | Hahn_only | -0.208 | 0.2232 | TRUE | FALSE |
| NIPA2 | -0.271130037 | 0.000000143325 | -0.0023138965045798 | 0.996268513045664 | -1 | TRUE | FALSE | 1 | Hahn_only | -0.181 | 0.002573 | TRUE | TRUE |
| TRAF3IP2-AS1 | 0.542766799 | 1.92906E-10 | 0.0028468256641131 | 0.996325362432265 | 1 | TRUE | FALSE | 1 | Hahn_only | 0.165 | 0.0368 | TRUE | TRUE |
| GMPR | -0.816791488 | 1.48632E-34 | -0.0019353946698374 | 0.996371997506732 | -1 | TRUE | FALSE | 1 | Hahn_only | -0.786 | 0.0001751 | TRUE | TRUE |
| ZCCHC24 | -0.201306023 | 0.000423536 | -0.0017507978731905 | 0.995984077925142 | -1 | TRUE | FALSE | 1 | Hahn_only | -0.029 | 0.7601 | TRUE | FALSE |
| LRRC14 | 0.143258823 | 0.000886889 | 0.0025853663177827 | 0.99561390362 | 1 | TRUE | FALSE | 1 | Hahn_only | 0.258 | 0.02413 | TRUE | TRUE |
| ATP1A3 | 0.285873607 | 0.000753409 | 0.0025437148300061 | 0.995777928288079 | 1 | TRUE | FALSE | 1 | Hahn_only | 0.419 | 0.0841 | TRUE | FALSE |
| RBPJ | -0.2214479 | 0.00000000942618 | -0.0011736903467249 | 0.99658452370094 | -1 | TRUE | FALSE | 1 | Hahn_only | -1.088 | 0.000002106 | TRUE | TRUE |
| CCDC58 | 0.264293227 | 0.0000252825 | 0.0026326699822196 | 0.996683258665242 | 1 | TRUE | FALSE | 1 | Hahn_only | 0.037 | 0.7625 | TRUE | FALSE |
| SGTA | -0.131691652 | 0.045350834 | -0.0213862210474949 | 0.951625989623341 | -1 | TRUE | FALSE | 1 | Hahn_only | -0.193 | 0.01551 | TRUE | TRUE |
| RPE | 0.16445064 | 0.001626913 | 0.0023029294971817 | 0.995606011747471 | 1 | TRUE | FALSE | 1 | Hahn_only | -0.229 | 0.0009018 | FALSE | TRUE |
| USP21 | 0.395286278 | 2.28058E-11 | 0.0017797557220893 | 0.997238877374226 | 1 | TRUE | FALSE | 1 | Hahn_only | 0.084 | 0.4911 | TRUE | FALSE |
| HDGFL2 | 0.157192451 | 0.001056591 | 0.0013635524973445 | 0.996268513045664 | 1 | TRUE | FALSE | 1 | Hahn_only | 0.087 | 0.3282 | TRUE | FALSE |
| SHISA5 | 0.188517488 | 0.014267934 | 0.0116375050925341 | 0.98319582089307 | 1 | TRUE | FALSE | 1 | Hahn_only | -0.047 | 0.7727 | FALSE | FALSE |
| XYLT2 | 0.30508903 | 0.00000000151548 | 0.0014525716514215 | 0.997699188234291 | 1 | TRUE | FALSE | 1 | Hahn_only | -0.063 | 0.4723 | FALSE | FALSE |
| CCNDBP1 | 0.129905174 | 0.003789406 | 0.0029709193190618 | 0.993911001358687 | 1 | TRUE | FALSE | 1 | Hahn_only | 0.146 | 0.08495 | TRUE | FALSE |
| BZW1 | -0.639283855 | 6.85384E-35 | -0.0014665503969444 | 0.997764401341658 | -1 | TRUE | FALSE | 1 | Hahn_only | -0.881 | 0.000001514 | TRUE | TRUE |
| AC079922.2 | 1.209532475 | 2.27674E-14 | 0.0046781108965848 | 0.997908231162034 | 1 | TRUE | FALSE | 1 | Hahn_only | 0.365 | 0.1887 | TRUE | FALSE |
| SPEN | -0.494773676 | 2.35321E-12 | -0.0007079134129644 | 0.997908231162034 | -1 | TRUE | FALSE | 1 | Hahn_only | -0.195 | 0.00003767 | TRUE | TRUE |
| RBM26-AS1 | 0.481511456 | 0.000406106 | 0.0042256924948371 | 0.997699188234291 | 1 | TRUE | FALSE | 1 | Hahn_only | 0.199 | 0.1254 | TRUE | FALSE |
| MRPL32 | 0.095622115 | 0.024470128 | 0.0120001331287151 | 0.973651158866094 | 1 | TRUE | FALSE | 1 | Hahn_only | -0.424 | 0.0008622 | FALSE | TRUE |
| FBRS | -0.128015183 | 0.008430858 | -0.0043396566327358 | 0.989691955992166 | -1 | TRUE | FALSE | 1 | Hahn_only | -0.05 | 0.4805 | TRUE | FALSE |
| AC069503.1 | 0.495827968 | 0.000154307 | 0.0022330178299826 | 0.998011746126676 | 1 | TRUE | FALSE | 1 | Hahn_only | 0.853 | 0.004784 | TRUE | TRUE |
| ARHGAP11A | -0.528138391 | 0.000491035 | -0.0044087815979604 | 0.997699188234291 | -1 | TRUE | FALSE | 1 | Hahn_only | -1.256 | 0.001138 | TRUE | TRUE |
| SPAG9 | -0.38385406 | 8.96958E-19 | -0.0005016825593678 | 0.998348124080072 | -1 | TRUE | FALSE | 1 | Hahn_only | -0.189 | 0.000448 | TRUE | TRUE |
| ABHD10 | 0.33954961 | 7.8807E-10 | 0.0011691109273182 | 0.998348124080072 | 1 | TRUE | FALSE | 1 | Hahn_only | 0.361 | 0.0001771 | TRUE | TRUE |
| CD36 | -0.535607533 | 0.0000000213623 | -0.0011630352133629 | 0.998348124080072 | -1 | TRUE | FALSE | 1 | Hahn_only | -0.413 | 0.007497 | TRUE | TRUE |
| S100A11 | -0.449485019 | 0.000174142 | -0.0026139091643304 | 0.998348124080072 | -1 | TRUE | FALSE | 1 | Hahn_only | | | | FALSE |
| HMCES | 0.10496893 | 0.012551967 | 0.0061398528120987 | 0.986132713581029 | 1 | TRUE | FALSE | 1 | Hahn_only | 0.052 | 0.4851 | TRUE | FALSE |
| CD38 | -1.602950806 | 2.09963E-33 | -0.0020887775989931 | 0.998696349097375 | -1 | TRUE | FALSE | 1 | Hahn_only | -0.762 | 0.001141 | TRUE | TRUE |
| USP18 | 0.541473994 | 0.0000136931 | 0.0030145875485722 | 0.998696349097375 | 1 | TRUE | FALSE | 1 | Hahn_only | 0.46 | 0.01693 | TRUE | TRUE |
| ITGA3 | -0.352670462 | 0.0000400413 | -0.0016373488033201 | 0.998696349097375 | -1 | TRUE | FALSE | 1 | Hahn_only | 0.151 | 0.2059 | FALSE | FALSE |
| SRD5A1 | 0.634116427 | 3.87775E-17 | 0.0016806369140692 | 0.998754331555308 | 1 | TRUE | FALSE | 1 | Hahn_only | 0.659 | 0.000001008 | TRUE | TRUE |
| CMSS1 | -0.450917498 | 5.7761E-10 | -0.0010231623408072 | 0.998867395272274 | -1 | TRUE | FALSE | 1 | Hahn_only | 0.339 | 0.008724 | FALSE | TRUE |

| gene | hahn_logFC | hahn_padj | meyer_logFC | meyer_FDR | direction | sig_hahn | sig_meyer | n_sig_bulk | sig_source | sc_logFC_pseudobulk | sc_adjP_pseudobulk | sc_same_direction | sc_sig_adjP_lt0.05 |
|---|---|---|---|---|---|---|---|---|---|---|---|---|---|
| CYP4V2 | 0.432306708 | 0.00300216 | 0.0045365509293404 | 0.995870638091197 | 1 | TRUE | FALSE | 1 | Hahn_only | 0.669 | 0.0001779 | TRUE | TRUE |
| DCP2 | 0.133750639 | 0.02725412 | 0.0114961734343322 | 0.971677108277517 | 1 | TRUE | FALSE | 1 | Hahn_only | -0.005 | 0.9432 | FALSE | FALSE |
| DHX8 | -0.465691195 | 1.77962E-26 | -0.0005246963258159 | 0.999016786165205 | -1 | TRUE | FALSE | 1 | Hahn_only | -0.126 | 0.02541 | TRUE | TRUE |
| LPIN1 | -0.678074619 | 7.81598E-14 | -0.0007945432081016 | 0.999016786165205 | -1 | TRUE | FALSE | 1 | Hahn_only | -0.637 | 0.000003253 | TRUE | TRUE |
| TDRD9 | -1.458601852 | 7.48671E-12 | -0.0039474234933703 | 0.999016786165205 | -1 | TRUE | FALSE | 1 | Hahn_only | 0.151 | 0.4232 | FALSE | FALSE |
| NPHP3 | 0.581715699 | 0.0000000188359 | 0.0011848905177887 | 0.999016786165205 | 1 | TRUE | FALSE | 1 | Hahn_only | 0.167 | 0.004441 | TRUE | TRUE |
| SERBP1P5 | -0.375974303 | 0.000000155246 | -0.0017069525678638 | 0.999098203069304 | -1 | TRUE | FALSE | 1 | Hahn_only | | | | FALSE |
| DDX49 | -0.213153951 | 0.0000539708 | -0.0009445610108096 | 0.999086408666686 | -1 | TRUE | FALSE | 1 | Hahn_only | -0.158 | 0.05019 | TRUE | FALSE |
| LRPPRC | -0.13559047 | 0.01665059 | -0.0078562257600001 | 0.982531615202715 | -1 | TRUE | FALSE | 1 | Hahn_only | -0.141 | 0.01027 | TRUE | TRUE |
| ADGRG1 | -0.552529003 | 3.5318E-10 | -0.0005442287001059 | 0.99925903879697 | -1 | TRUE | FALSE | 1 | Hahn_only | -0.073 | 0.7397 | TRUE | FALSE |
| BHLHE41 | 0.430872344 | 0.000000999578 | 0.0006345579309978 | 0.999337476691529 | 1 | TRUE | FALSE | 1 | Hahn_only | 0.22 | 0.3585 | TRUE | FALSE |
| MCTS1 | 0.150551583 | 0.006755054 | 0.0051996639416217 | 0.992705428687074 | 1 | TRUE | FALSE | 1 | Hahn_only | -0.112 | 0.1291 | FALSE | FALSE |
| ZNF649 | -0.143626213 | 0.006159173 | -0.0040001008821107 | 0.993343433504486 | -1 | TRUE | FALSE | 1 | Hahn_only | -0.17 | 0.0929 | TRUE | FALSE |
| BICRAL | -0.164239331 | 0.00094515 | -0.0006706660302641 | 0.998696349097375 | -1 | TRUE | FALSE | 1 | Hahn_only | 0.162 | 0.002362 | FALSE | TRUE |
| LAMA2 | -0.805515609 | 4.71945E-20 | -0.0002990968487923 | 0.999731515048581 | -1 | TRUE | FALSE | 1 | Hahn_only | -1.118 | 0.000000003037 | TRUE | TRUE |
| MCM6 | 0.632124647 | 4.86928E-16 | 0.0003370113842817 | 0.999731515048581 | 1 | TRUE | FALSE | 1 | Hahn_only | 0.221 | 0.1765 | TRUE | FALSE |
| DICER1-AS1 | 0.85837524 | 5.73237E-14 | 0.0004807401897021 | 0.999731515048581 | 1 | TRUE | FALSE | 1 | Hahn_only | 0.415 | 0.000335 | TRUE | TRUE |
| SLC2A3 | -1.286216601 | 6.01453E-10 | -0.0016720121822914 | 0.999731515048581 | -1 | TRUE | FALSE | 1 | Hahn_only | -0.698 | 0.00668 | TRUE | TRUE |
| DYNC1H1 | -0.38694816 | 0.0000000406765 | -0.0001808461087315 | 0.999731515048581 | -1 | TRUE | FALSE | 1 | Hahn_only | -0.012 | 0.8182 | TRUE | FALSE |
| HOMEZ | -0.113908262 | 0.033384638 | -0.0196572228585569 | 0.966376353080948 | -1 | TRUE | FALSE | 1 | Hahn_only | -0.063 | 0.594 | TRUE | FALSE |
| ATXN7L2 | 0.517172719 | 0.0000509387 | 0.0008172674590654 | 0.999731515048581 | 1 | TRUE | FALSE | 1 | Hahn_only | 0.026 | 0.9147 | TRUE | FALSE |
| ITGA2 | 1.111979709 | 0.0000925803 | 0.0015861543803801 | 0.999731515048581 | 1 | TRUE | FALSE | 1 | Hahn_only | 1.275 | 0.0001226 | TRUE | TRUE |
| CGNL1 | 0.479972938 | 0.000919018 | 0.0025470526102654 | 0.998905136891306 | 1 | TRUE | FALSE | 1 | Hahn_only | 1.311 | 0.00003136 | TRUE | TRUE |
| HERC3 | -0.268534917 | 0.00000204847 | -2.4484886458343E-05 | 0.999827218041368 | -1 | TRUE | FALSE | 1 | Hahn_only | 0.071 | 0.4092 | FALSE | FALSE |
| MED31 | 0.154173486 | 0.012446827 | 0.0177932765275537 | 0.987452032323612 | 1 | TRUE | FALSE | 1 | Hahn_only | -0.075 | 0.6231 | FALSE | FALSE |
| MBOAT7 | 0.341957514 | 0.000239612 | 0.000120159119727 | 0.999827218041368 | 1 | TRUE | FALSE | 1 | Hahn_only | 0.324 | 0.003975 | TRUE | TRUE |
| TMEM47 | -0.169791397 | 0.006814936 | -0.0032290982400549 | 0.993472812325147 | -1 | TRUE | FALSE | 1 | Hahn_only | -0.38 | 0.0896 | TRUE | FALSE |
| S100A6 | -0.265648328 | 0.023620299 | -0.0255886724006242 | 0.976963449428716 | -1 | TRUE | FALSE | 1 | Hahn_only | -0.83 | 0.004696 | TRUE | TRUE |
| PMS2P1 | 0.198630625 | 0.002319447 | 0.0014996639197332 | 0.998348124080072 | 1 | TRUE | FALSE | 1 | Hahn_only | | | | FALSE |
| PPP1R8 | -0.090987162 | 0.002333816 | -0.0007373297287168 | 0.998754331555308 | -1 | TRUE | FALSE | 1 | Hahn_only | -0.066 | 0.2899 | TRUE | FALSE |
| MED30 | 0.178465946 | 0.01528185 | 0.0135554441524184 | 0.986156806734577 | 1 | TRUE | FALSE | 1 | Hahn_only | -0.192 | 0.08389 | FALSE | FALSE |
| TCF3 | 0.139815172 | 0.013871955 | 0.0063951940320508 | 0.987711596997639 | 1 | TRUE | FALSE | 1 | Hahn_only | -0.028 | 0.7759 | FALSE | FALSE |
| ZNHIT1 | 0.113537058 | 0.021001305 | 0.009590062131812 | 0.980623832161064 | 1 | TRUE | FALSE | 1 | Hahn_only | 0.13 | 0.6159 | TRUE | FALSE |
| QTRT2 | -0.144836915 | 0.0422809 | -0.0277568228691464 | 0.959432822231098 | -1 | TRUE | FALSE | 1 | Hahn_only | 0.127 | 0.0441 | FALSE | TRUE |
| FAM118A | 0.484034024 | 0.006505207 | 0.0059738771056812 | 0.995268995631236 | 1 | TRUE | FALSE | 1 | Hahn_only | -0.09 | 0.7082 | FALSE | FALSE |
| SELENOM | -0.229094547 | 0.016805373 | -0.0127045464596547 | 0.985378149602289 | -1 | TRUE | FALSE | 1 | Hahn_only | -2.087 | 0.0002006 | TRUE | TRUE |
| AC005618.1 | 0.281530531 | 0.010279132 | 0.0074796991742375 | 0.991931527974326 | 1 | TRUE | FALSE | 1 | Hahn_only | 0.357 | 0.2112 | TRUE | FALSE |
| LMBR1L | 0.235612725 | 0.021529093 | 0.0100842887889991 | 0.980793789831951 | 1 | TRUE | FALSE | 1 | Hahn_only | -0.174 | 0.0008074 | FALSE | TRUE |
| F10 | 0.370945505 | 0.034817456 | 0.0457060923743836 | 0.967719575162266 | 1 | TRUE | FALSE | 1 | Hahn_only | 0.319 | 0.0858 | TRUE | FALSE |
| RUSC2 | -0.16564436 | 0.003399133 | -0.0003386494721589 | 0.999731515048581 | -1 | TRUE | FALSE | 1 | Hahn_only | -0.125 | 0.1346 | TRUE | FALSE |
| STARD7-AS1 | -0.198551367 | 0.007807743 | -0.0040323212481457 | 0.99561390362 | -1 | TRUE | FALSE | 1 | Hahn_only | -0.246 | 0.001168 | TRUE | TRUE |
| SREK1IP1 | -0.131635315 | 0.015553739 | -0.0056362157649139 | 0.988435687129312 | -1 | TRUE | FALSE | 1 | Hahn_only | -0.203 | 0.00001095 | TRUE | TRUE |
| DCTN3 | 0.11796625 | 0.01652227 | 0.0056929283773181 | 0.987605759100319 | 1 | TRUE | FALSE | 1 | Hahn_only | | | | FALSE |
| SETD6 | -0.295895828 | 0.005048634 | -0.0002564109597931 | 0.999827218041368 | -1 | TRUE | FALSE | 1 | Hahn_only | -0.551 | 0.0007972 | TRUE | TRUE |
| LGALS1 | 0.235964472 | 0.005163975 | 5.80976496693993E-05 | 0.999827218041368 | 1 | TRUE | FALSE | 1 | Hahn_only | | | | FALSE |
| FBXO36 | 0.307980174 | 0.008907504 | 0.0058611605878603 | 0.996239732678799 | 1 | TRUE | FALSE | 1 | Hahn_only | -0.157 | 0.08207 | FALSE | FALSE |
| ZBTB34 | -0.129571939 | 0.017925037 | -0.0071536939439643 | 0.987452032323612 | -1 | TRUE | FALSE | 1 | Hahn_only | -0.103 | 0.3923 | TRUE | FALSE |
| FARSA | -0.131386633 | 0.019588882 | -0.0071907334050192 | 0.985897156764315 | -1 | TRUE | FALSE | 1 | Hahn_only | -0.158 | 0.02592 | TRUE | TRUE |
| PNRC1 | -0.209234324 | 0.028928033 | -0.0116811113973209 | 0.97665740182712 | -1 | TRUE | FALSE | 1 | Hahn_only | -0.784 | 0.002071 | TRUE | TRUE |
| ABCG1 | -0.479493382 | 0.007547574 | -0.0021290899881731 | 0.998905136891306 | -1 | TRUE | FALSE | 1 | Hahn_only | -0.33 | 0.1502 | TRUE | FALSE |
| ZHX2 | -0.117184563 | 0.03115105 | -0.0092341265811958 | 0.976110116155788 | -1 | TRUE | FALSE | 1 | Hahn_only | -0.178 | 0.03164 | TRUE | TRUE |
| NAPB | 0.174246379 | 0.010788184 | 0.0025996602035716 | 0.99658452370094 | 1 | TRUE | FALSE | 1 | Hahn_only | 0.043 | 0.4369 | TRUE | FALSE |
| CENPQ | -0.191098063 | 0.01997508 | -0.0158467552367801 | 0.988435687129312 | -1 | TRUE | FALSE | 1 | Hahn_only | 0.206 | 0.08172 | FALSE | FALSE |
| FADS1 | -0.182409086 | 0.021099447 | -0.0073368945308775 | 0.987605759100319 | -1 | TRUE | FALSE | 1 | Hahn_only | -0.168 | 0.0933 | TRUE | FALSE |
| FIBP | 0.137197243 | 0.039094994 | 0.0169832721864717 | 0.970206165296516 | 1 | TRUE | FALSE | 1 | Hahn_only | | | | FALSE |
| CSRP1 | -0.229847367 | 0.009798684 | -0.0006254981829119 | 0.999709624607328 | -1 | TRUE | FALSE | 1 | Hahn_only | 0.265 | 0.3377 | FALSE | FALSE |

| gene | hahn_logFC | hahn_padj | meyer_logFC | meyer_FDR | direction | sig_hahn | sig_meyer | n_sig_bulk | sig_source | sc_logFC_pseudobulk | sc_adjP_pseudobulk | sc_same_direction | sc_sig_adjP_lt0.05 |
|---|---|---|---|---|---|---|---|---|---|---|---|---|---|
| MGME1 | 0.148734908 | 0.010664973 | 0.0010228737218522 | 0.999016786165205 | 1 | TRUE | FALSE | 1 | Hahn_only | 0.092 | 0.3049 | TRUE | FALSE |
| RBFOX1 | 0.225507868 | 0.012618878 | 0.0015589262946645 | 0.997699188234291 | 1 | TRUE | FALSE | 1 | Hahn_only | -0.037 | 0.8609 | FALSE | FALSE |
| NRSN2 | -0.174498696 | 0.01277333 | -0.0024864305432361 | 0.997699188234291 | -1 | TRUE | FALSE | 1 | Hahn_only | -0.162 | 0.07486 | TRUE | FALSE |
| ZNF501 | 0.203927446 | 0.032682715 | 0.0207433411420894 | 0.978096596648175 | 1 | TRUE | FALSE | 1 | Hahn_only | 0.538 | 0.005379 | TRUE | TRUE |
| ZFX | -0.258819226 | 0.014627117 | -0.002835795907151 | 0.996371997506732 | -1 | TRUE | FALSE | 1 | Hahn_only | -0.136 | 0.002397 | TRUE | TRUE |
| PRPF38B | -0.139258236 | 0.01535874 | -0.0017275462491614 | 0.995870638091197 | -1 | TRUE | FALSE | 1 | Hahn_only | -0.19 | 0.002203 | TRUE | TRUE |
| ACTN4 | -0.218640436 | 0.01306208 | -0.0007400470911386 | 0.998905136891306 | -1 | TRUE | FALSE | 1 | Hahn_only | -0.145 | 0.3579 | TRUE | FALSE |
| ACACA | -0.178020228 | 0.033041413 | -0.0100656154402274 | 0.978947814437741 | -1 | TRUE | FALSE | 1 | Hahn_only | -0.188 | 0.03867 | TRUE | TRUE |
| GTPBP8 | -0.121802054 | 0.040802808 | -0.0191619149684381 | 0.972150060463634 | -1 | TRUE | FALSE | 1 | Hahn_only | -0.195 | 0.01605 | TRUE | TRUE |
| SPECC1L | 0.124594474 | 0.013365906 | 3.40322668127802E-05 | 0.999827218041368 | 1 | TRUE | FALSE | 1 | Hahn_only | 0.021 | 0.6952 | TRUE | FALSE |
| GTPBP10 | 0.123359658 | 0.029610455 | 0.0087442472239659 | 0.984726819171825 | 1 | TRUE | FALSE | 1 | Hahn_only | -0.027 | 0.7175 | FALSE | FALSE |
| LINC02432 | 0.652772241 | 0.015382718 | 0.0016520312970838 | 0.999731515048581 | 1 | TRUE | FALSE | 1 | Hahn_only | 0.078 | 0.8151 | TRUE | FALSE |
| TMCO3 | -0.172610642 | 0.040201607 | -0.0142710642696252 | 0.975385964065122 | -1 | TRUE | FALSE | 1 | Hahn_only | -0.071 | 0.4043 | TRUE | FALSE |
| PLEKHO2 | -0.22308902 | 0.047778819 | -0.0306644855522488 | 0.968244906250624 | -1 | TRUE | FALSE | 1 | Hahn_only | -0.167 | 0.4492 | TRUE | FALSE |
| AGFG2 | -0.160181723 | 0.024062225 | -0.0045631114826266 | 0.992880323597671 | -1 | TRUE | FALSE | 1 | Hahn_only | -0.111 | 0.3417 | TRUE | FALSE |
| DHRSX | -0.17577921 | 0.028059223 | -0.0070688926041895 | 0.989964467036173 | -1 | TRUE | FALSE | 1 | Hahn_only | -0.053 | 0.5886 | TRUE | FALSE |
| SLCO2B1 | 0.357924246 | 0.022741597 | 0.0037705602913078 | 0.99561390362 | 1 | TRUE | FALSE | 1 | Hahn_only | -0.22 | 0.2887 | FALSE | FALSE |
| CMAS | -0.088883857 | 0.031067835 | -0.005428530547194 | 0.987389825573361 | -1 | TRUE | FALSE | 1 | Hahn_only | 0.022 | 0.8332 | FALSE | FALSE |
| LINC00265 | 0.378202392 | 0.02473844 | 0.0083958682985534 | 0.993911001358687 | 1 | TRUE | FALSE | 1 | Hahn_only | -0.122 | 0.1057 | FALSE | FALSE |
| RBL1 | -0.146112789 | 0.040023085 | -0.0135099053471736 | 0.978664014014825 | -1 | TRUE | FALSE | 1 | Hahn_only | 0.186 | 0.0004789 | FALSE | TRUE |
| CENPP | 0.265006025 | 0.025012721 | 0.0055715138032269 | 0.99399756181179 | 1 | TRUE | FALSE | 1 | Hahn_only | 0.385 | 0.02316 | TRUE | TRUE |
| VDAC2 | -0.091648539 | 0.036103385 | -0.0065959725838595 | 0.983560791183456 | -1 | TRUE | FALSE | 1 | Hahn_only | -0.386 | 0.008482 | TRUE | TRUE |
| CCDC91 | -0.121973899 | 0.03407819 | -0.0048868232918956 | 0.985877362188645 | -1 | TRUE | FALSE | 1 | Hahn_only | -0.429 | 0.0000001263 | TRUE | TRUE |
| PTPMT1 | -0.162984904 | 0.040798229 | -0.0248603362643684 | 0.979885601122818 | -1 | TRUE | FALSE | 1 | Hahn_only | | | | FALSE |
| MGP | -0.338035035 | 0.034886854 | -0.021952058526588 | 0.986132713581029 | -1 | TRUE | FALSE | 1 | Hahn_only | -0.559 | 0.04078 | TRUE | TRUE |
| LIMCH1 | 0.002247627 | 0.971987461 | 0.21726007997531 | 0.0506848726527345 | 1 | FALSE | TRUE | 1 | Meyer_only | 0.154 | 0.1557 | TRUE | FALSE |
| FAM210B | -0.128606078 | 0.02953769 | -0.0029316893999054 | 0.993472812325147 | -1 | TRUE | FALSE | 1 | Hahn_only | 0.017 | 0.9581 | FALSE | FALSE |
| CNTNAP3 | 0.475692484 | 0.038792026 | 0.016732843330754 | 0.984726819171825 | 1 | TRUE | FALSE | 1 | Hahn_only | 0.274 | 0.4129 | TRUE | FALSE |
| RAD23A | -0.103006161 | 0.0489682 | -0.0093031850919388 | 0.974587546087911 | -1 | TRUE | FALSE | 1 | Hahn_only | -0.478 | 0.000004338 | TRUE | TRUE |
| PCOLCE | 0.253879835 | 0.036326795 | 0.015428877026058 | 0.987605759100319 | 1 | TRUE | FALSE | 1 | Hahn_only | 0.375 | 0.06265 | TRUE | FALSE |
| MT-ND3 | 0.212071509 | 0.029432871 | 0.0037292994622685 | 0.995870638091197 | 1 | TRUE | FALSE | 1 | Hahn_only | | | | FALSE |
| GIMAP1 | 0.194191302 | 0.048025224 | 0.0157778605646391 | 0.977560254289539 | 1 | TRUE | FALSE | 1 | Hahn_only | 0.451 | 0.02675 | TRUE | TRUE |
| MEF2A | -0.142027531 | 0.028185767 | -0.0009113809995895 | 0.997908231162034 | -1 | TRUE | FALSE | 1 | Hahn_only | 0.012 | 0.8988 | FALSE | FALSE |
| USP42 | -0.103063291 | 0.030888617 | -0.0024980979852155 | 0.995870638091197 | -1 | TRUE | FALSE | 1 | Hahn_only | 0.024 | 0.6945 | FALSE | FALSE |
| CHAMP1 | -0.093064474 | 0.033062166 | -0.0007230182788487 | 0.999086408666686 | -1 | TRUE | FALSE | 1 | Hahn_only | -0.161 | 0.1753 | TRUE | FALSE |
| RNF25 | 0.116060725 | 0.044085922 | 0.0078006340798653 | 0.988571028747111 | 1 | TRUE | FALSE | 1 | Hahn_only | -0.062 | 0.662 | FALSE | FALSE |
| AL159166.1 | 0.350796942 | 0.040868921 | 0.008368858542758 | 0.992843244866307 | 1 | TRUE | FALSE | 1 | Hahn_only | | | | FALSE |
| FAM120AOS | 0.090740506 | 0.040280153 | 0.0016403435293649 | 0.995870638091197 | 1 | TRUE | FALSE | 1 | Hahn_only | -0.008 | 0.952 | FALSE | FALSE |
| TUBB | -0.20636479 | 0.042307877 | -0.0043742557166562 | 0.993911001358687 | -1 | TRUE | FALSE | 1 | Hahn_only | -0.123 | 0.6794 | TRUE | FALSE |
| RDH11 | -0.091698806 | 0.042558233 | -0.0033966004595845 | 0.994693481070601 | -1 | TRUE | FALSE | 1 | Hahn_only | -0.024 | 0.8565 | TRUE | FALSE |
| RBP7 | 0.266985986 | 0.040071377 | 0.0013210396017645 | 0.999016786165205 | 1 | TRUE | FALSE | 1 | Hahn_only | 0.672 | 0.02191 | TRUE | TRUE |

| item | value |
| --- | ---: |
| universe_both_bulk_cohorts | 12816 |
| robust_n | 3625 |
| robust_up | 1593 |
| robust_down | 2032 |
| robust_with_sc_samedir | 2541 |
| robust_with_sc_samedir_and_sig | 1483 |
| robust_sc_opposite | 715 |
| robust_sigsource_both | 16 |
| robust_sigsource_Hahn_only | 3592 |
| robust_sigsource_Meyer_only | 17 |
| nppa_nppb_in_set | 1 |

| set | ONTOLOGY | ID | Description | GeneRatio | BgRatio | pvalue | p.adjust | qvalue | geneID | Count | contains_NPPA | contains_NPPB |
|---|---|---|---|---|---|---|---|---|---|---|---|---|
| robust_down | BP | GO:0001701 | in utero embryonic development | 93/1829 | 328/10880 | 8.08072694623959E-08 | 0.0004163998595397 | 0.000384642602641 | MGAT1/GATA2/MXI1/PTH1R/KLF4/EGFR/SOX18/WDR19 | 93 | FALSE | FALSE |
| robust_down | BP | GO:0032870 | cellular response to hormone stimulus | 127/1829 | 500/10880 | 3.9659772224475E-07 | 0.0010218340313636 | 0.0009439025789425 | KLF3/PID1/TNS2/SREBF1/ASXL1/IRS1/KLF4/RELA/ZF | 127 | FALSE | FALSE |
| robust_down | BP | GO:0060317 | cardiac epithelial to mesenchymal transition | 15/1829 | 27/10880 | 5.2440958987567E-06 | 0.0067354197089189 | 0.0062217344875711 | ADAM15/TGFBR3/SNAI1/BMP2/EMP2/TBX3/TGFBR2/M | 15 | FALSE | FALSE |
| robust_down | BP | GO:0071396 | cellular response to lipid | 109/1829 | 436/10880 | 5.88370054801422E-06 | 0.0067354197089189 | 0.0062217344875711 | PID1/SREBF1/IRS1/KLF4/MMP2/RELA/JUND/ZFP36L2/ | 109 | FALSE | FALSE |
| robust_down | BP | GO:0043009 | chordate embryonic development | 121/1829 | 496/10880 | 6.53543538610414E-06 | 0.0067354197089189 | 0.0062217344875711 | MGAT1/GATA2/BRD2/MXI1/PTH1R/KLF4/EGFR/SOX18/ | 121 | FALSE | FALSE |
| robust_down | BP | GO:0030855 | epithelial cell differentiation | 101/1829 | 412/10880 | 3.07339952792934E-05 | 0.0214535455161374 | 0.0198173639931718 | GATA2/ASXL1/KLF4/SPRY2/SOX18/PTCH1/CD109/MYO7 | 101 | FALSE | FALSE |
| robust_down | BP | GO:0010876 | lipid localization | 75/1829 | 287/10880 | 3.49631428995206E-05 | 0.0214535455161374 | 0.0198173639931718 | PTCH1/IRS2/PLTP/APOB/C3/AKR1C1/RXRA/GULP1/SLC | 75 | FALSE | FALSE |
| robust_down | BP | GO:0043434 | response to peptide hormone | 85/1829 | 335/10880 | 3.50337376430924E-05 | 0.0214535455161374 | 0.0198173639931718 | KLF3/PID1/TNS2/SREBF1/IRS1/KLF4/RELA/JUND/STAT | 85 | FALSE | FALSE |
| robust_down | BP | GO:0032868 | response to insulin | 58/1829 | 208/10880 | 3.74698058694424E-05 | 0.0214535455161374 | 0.0198173639931718 | PID1/TNS2/SREBF1/IRS1/RELA/KBTBD2/IRS2/SP1/LPI | 58 | FALSE | FALSE |
| robust_down | BP | GO:0071375 | cellular response to peptide hormone stimulus | 68/1829 | 257/10880 | 5.27224528597043E-05 | 0.0262461292220454 | 0.0242444352992308 | KLF3/PID1/TNS2/SREBF1/IRS1/KLF4/RELA/STAT6/KBT | 68 | FALSE | FALSE |
| robust_down | BP | GO:0048568 | embryonic organ development | 74/1829 | 286/10880 | 5.60270563637685E-05 | 0.0262461292220454 | 0.0242444352992308 | GATA2/SPRY2/EGFR/SOX18/WDR19/PTCH1/MYO7A/HES | 74 | FALSE | FALSE |
| robust_down | BP | GO:0006869 | lipid transport | 71/1829 | 273/10880 | 6.60789191733617E-05 | 0.0283753892083611 | 0.0262113046054335 | PTCH1/IRS2/PLTP/APOB/AKR1C1/RXRA/GULP1/SLC27A | 71 | FALSE | FALSE |
| robust_down | BP | GO:0045444 | fat cell differentiation | 52/1829 | 186/10880 | 8.61229790957387E-05 | 0.0341378239446417 | 0.031534260038132 | GATA2/SREBF1/ASXL1/KLF4/NEGR1/GRK5/ZFP36L2/ZN | 52 | FALSE | FALSE |
| robust_down | BP | GO:0032869 | cellular response to insulin stimulus | 48/1829 | 169/10880 | 0.0001042921262443 | 0.035952994907451 | 0.0332109947136555 | PID1/TNS2/SREBF1/IRS1/RELA/KBTBD2/IRS2/SP1/LPI | 48 | FALSE | FALSE |
| robust_down | BP | GO:0043588 | skin development | 44/1829 | 151/10880 | 0.0001046564959463 | 0.035952994907451 | 0.0332109947136555 | KLF4/RELA/EGFR/SOX18/CD109/JUP/LAMA5/SLC27A4/ | 44 | FALSE | FALSE |
| robust_down | BP | GO:0006766 | vitamin metabolic process | 11/1829 | 20/10880 | 0.0001118789990298 | 0.0360320301250455 | 0.0332840022113752 | PLTP/UBIAD1/RFK/SNAI1/CD320/TPK1/PDXK/RDH10/AK | 11 | FALSE | FALSE |
| robust_down | BP | GO:0070542 | response to fatty acid | 18/1829 | 44/10880 | 0.0001303890854363 | 0.0375408497239849 | 0.034677749793551 | PID1/SREBF1/IRS1/JUND/HES1/AKR1C1/ACSL1/FOXO1/ | 18 | FALSE | FALSE |
| robust_down | BP | GO:1901699 | cellular response to nitrogen compound | 110/1829 | 472/10880 | 0.0001311343479588 | 0.0375408497239849 | 0.034677749793551 | KLF3/PID1/TNS2/SREBF1/IRS1/KLF4/RELA/PALM/STA | 110 | FALSE | FALSE |
| robust_down | BP | GO:0001659 | temperature homeostasis | 39/1829 | 131/10880 | 0.0001540355508284 | 0.0417760628115155 | 0.0385899590496437 | MCRIP2/STAT6/KDM1A/EBF2/ADAMTS5/ID1/IP6K1/ATF | 39 | FALSE | FALSE |
| robust_down | BP | GO:1990845 | adaptive thermogenesis | 38/1829 | 127/10880 | 0.0001658387315282 | 0.0427283491782555 | 0.0394696181037252 | MCRIP2/STAT6/KDM1A/EBF2/ADAMTS5/ID1/IP6K1/ATF | 38 | FALSE | FALSE |
| robust_down | BP | GO:0001678 | intracellular glucose homeostasis | 34/1829 | 111/10880 | 0.0002193852986901 | 0.0524751956504178 | 0.0484731091201221 | RACK1/IRS2/PIM3/ICAM1/JAGN1/UNC13B/SERPINF1/K | 34 | FALSE | FALSE |
| robust_down | BP | GO:0055088 | lipid homeostasis | 36/1829 | 120/10880 | 0.0002299430978319 | 0.0524751956504178 | 0.0484731091201221 | NEGR1/ACSM3/IRS2/APOB/AKR1C1/ACACB/FUNDC2/TS | 36 | FALSE | FALSE |
| robust_down | BP | GO:0030856 | regulation of epithelial cell differentiation | 29/1829 | 90/10880 | 0.0002397098534918 | 0.0524751956504178 | 0.0484731091201221 | SPRY2/PTCH1/CD109/HES1/KEAP1/BMP2/NCOA3/TBX3/ | 29 | FALSE | FALSE |
| robust_down | BP | GO:0106106 | cold-induced thermogenesis | 35/1829 | 116/10880 | 0.0002470595300865 | 0.0524751956504178 | 0.0484731091201221 | MCRIP2/STAT6/KDM1A/EBF2/ADAMTS5/ID1/IP6K1/ATF | 35 | FALSE | FALSE |
| robust_down | BP | GO:2000514 | regulation of CD4-positive, alpha-beta T cell activation | 18/1829 | 46/10880 | 0.0002545856571434 | 0.0524751956504178 | 0.0484731091201221 | BRD2/MALT1/EP300/RARA/NFKBIZ/ANXA1/CD55/TGFBR | 18 | FALSE | FALSE |
| robust_down | BP | GO:0071402 | cellular response to lipoprotein particle stimulus | 14/1829 | 32/10880 | 0.0003154704520081 | 0.0608622625641061 | 0.0562205258694246 | APOB/RXRA/NPC1/FUT1/LDLR/ABCA1/PPARG/CD9/MIA | 14 | FALSE | FALSE |
| robust_down | BP | GO:0120161 | regulation of cold-induced thermogenesis | 34/1829 | 113/10880 | 0.0003188979408559 | 0.0608622625641061 | 0.0562205258694246 | STAT6/KDM1A/EBF2/ADAMTS5/ID1/IP6K1/ATF4/LGR4/ | 34 | FALSE | FALSE |
| robust_down | BP | GO:0003198 | epithelial to mesenchymal transition involved in endoca | 8/1829 | 13/10880 | 0.0003633341489208 | 0.0668664596210391 | 0.061766805316543 | SNAI1/TGFBR2/MSX1/ENG/SMAD4/TGFBR1/HEYL/RBPJ | 8 | FALSE | FALSE |
| robust_down | BP | GO:0042632 | cholesterol homeostasis | 22/1829 | 63/10880 | 0.000376483298062 | 0.0668971874108128 | 0.0617951896129379 | NEGR1/ACSM3/APOB/AKR1C1/TSKU/SOAT1/NPC1/SIRT1 | 22 | FALSE | FALSE |
| robust_down | BP | GO:0007266 | Rho protein signal transduction | 36/1829 | 124/10880 | 0.0004630053347408 | 0.0749102851241017 | 0.069197158391369 | EPS8/CDC42EP2/PLXNB1/RIPOR1/LPAR1/PKP4/TEK/M | 36 | FALSE | FALSE |
| robust_down | BP | GO:0031638 | zymogen activation | 14/1829 | 33/10880 | 0.0004638913371906 | 0.0749102851241017 | 0.069197158391369 | THBD/CTSH/C1R/ENO1/C1S/ANXA2/ANXA2P2/VSIR/MM | 14 | FALSE | FALSE |
| robust_down | BP | GO:0010742 | macrophage derived foam cell differentiation | 12/1829 | 26/10880 | 0.0004651909807823 | 0.0749102851241017 | 0.069197158391369 | APOB/CSF1/SOAT1/AGTR1/ABCA1/PLA2G2A/PPARG/NF | 12 | FALSE | FALSE |
| robust_down | BP | GO:0055092 | sterol homeostasis | 22/1829 | 64/10880 | 0.0004839090333029 | 0.0755631287457571 | 0.0698002120764223 | NEGR1/ACSM3/APOB/AKR1C1/TSKU/SOAT1/NPC1/SIRT1 | 22 | FALSE | FALSE |
| robust_down | BP | GO:0009611 | response to wounding | 94/1829 | 406/10880 | 0.0005020632277298 | 0.0760921121321076 | 0.070288851882172 | GATA2/SERPING1/KLF4/MMP2/PROCR/ZFP36L2/AXL/CD | 94 | FALSE | FALSE |
| robust_down | BP | GO:0051336 | regulation of hydrolase activity | 40/1829 | 144/10880 | 0.0006204080186391 | 0.0828105988906107 | 0.0764949448320021 | TBC1D2/RACK1/PLXNB1/RIPOR1/WRN/SH3BP4/BMP2/S | 40 | FALSE | FALSE |
| robust_down | BP | GO:0034367 | protein-containing complex remodeling | 10/1829 | 20/10880 | 0.0006340927665909 | 0.0828105988906107 | 0.0764949448320021 | PLTP/APOB/AGTR1/FURIN/PLA2G2A/PCSK6/GPIHBP1/T | 10 | FALSE | FALSE |
| robust_down | BP | GO:0048514 | blood vessel morphogenesis | 109/1829 | 486/10880 | 0.0006475619572757 | 0.0828105988906107 | 0.0764949448320021 | DCN/GATA2/KLF4/MMP2/RELA/WASF2/HIF3A/SPRY2/S | 109 | FALSE | FALSE |
| robust_down | BP | GO:0050865 | regulation of cell activation | 93/1829 | 404/10880 | 0.0006560097618511 | 0.0828105988906107 | 0.0764949448320021 | BRD2/JUND/ZFP36L2/STAT6/AXL/MALT1/IRS2/CALHM2 | 93 | FALSE | FALSE |
| robust_down | BP | GO:0008228 | opsonization | 7/1829 | 11/10880 | 0.0006595116286603 | 0.0828105988906107 | 0.0764949448320021 | C3/C1R/C1S/C4A/FCN3/C4B/PLA2G5 | 7 | FALSE | FALSE |
| robust_down | BP | GO:0010612 | regulation of cardiac muscle adaptation | 7/1829 | 11/10880 | 0.0006595116286603 | 0.0828105988906107 | 0.0764949448320021 | ACACB/PPP3CA/FOXO1/SMAD3/MLIP/ERRFI1/PPARG | 7 | FALSE | FALSE |
| robust_down | BP | GO:1903242 | regulation of cardiac muscle hypertrophy in response to | 7/1829 | 11/10880 | 0.0006595116286603 | 0.0828105988906107 | 0.0764949448320021 | ACACB/PPP3CA/FOXO1/SMAD3/MLIP/ERRFI1/PPARG | 7 | FALSE | FALSE |
| robust_down | BP | GO:0001890 | placenta development | 31/1829 | 104/10880 | 0.0006855487948555 | 0.0828105988906107 | 0.0764949448320021 | GATA2/EGFR/HES1/BIRC2/HS6ST1/ADA/SNAI1/EPAS1/ | 31 | FALSE | FALSE |
| robust_down | BP | GO:0090077 | foam cell differentiation | 12/1829 | 27/10880 | 0.0007102513784699 | 0.0828105988906107 | 0.0764949448320021 | APOB/CSF1/SOAT1/AGTR1/ABCA1/PLA2G2A/PPARG/NF | 12 | FALSE | FALSE |
| robust_down | BP | GO:0009110 | vitamin biosynthetic process | 8/1829 | 14/10880 | 0.0007229659909653 | 0.0828105988906107 | 0.0764949448320021 | PLTP/UBIAD1/RFK/SNAI1/TPK1/PDXK/SLC25A19/SLC19A | 8 | FALSE | FALSE |
| robust_down | BP | GO:0002573 | myeloid leukocyte differentiation | 46/1829 | 173/10880 | 0.0007231664952605 | 0.0828105988906107 | 0.0764949448320021 | GATA2/LTBR/KLF10/CD109/CTNNBIP1/RXRA/JAGN1/RI | 46 | FALSE | FALSE |
| robust_down | BP | GO:0030099 | myeloid cell differentiation | 78/1829 | 330/10880 | 0.000779031987895 | 0.0872685181222428 | 0.0806128752691395 | GATA2/LTBR/WASF2/ZNF385A/KLF10/CD109/CTNNBIP1 | 78 | FALSE | FALSE |
| robust_down | BP | GO:0061614 | miRNA transcription | 21/1829 | 62/10880 | 0.0008049582899871 | 0.0882542567724201 | 0.0815234353263574 | GATA2/SREBF1/KLF4/RELA/EGFR/BMP2/RARA/NFATC4 | 21 | FALSE | FALSE |
| robust_down | BP | GO:2000516 | positive regulation of CD4-positive, alpha-beta T cell acti | 11/1829 | 24/10880 | 0.0008631642019257 | 0.0920386808792888 | 0.0850192355880874 | BRD2/MALT1/EP300/RARA/NFKBIZ/ANXA1/CD55/TGFBR | 11 | FALSE | FALSE |
| robust_down | BP | GO:0009913 | epidermal cell differentiation | 30/1829 | 101/10880 | 0.0008846614852529 | 0.0920386808792888 | 0.0850192355880874 | KLF4/PTCH1/CD109/MYO7A/HES1/KEAP1/PPP3CA/NFKB | 30 | FALSE | FALSE |
| robust_down | BP | GO:0035023 | regulation of Rho protein signal transduction | 24/1829 | 75/10880 | 0.0008930591973538 | 0.0920386808792888 | 0.0850192355880874 | EPS8/PLXNB1/RIPOR1/LPAR1/PKP4/TEK/MYO9B/CDC42 | 24 | FALSE | FALSE |
| robust_down | BP | GO:0071825 | protein-lipid complex organization | 14/1829 | 35/10880 | 0.0009427110206437 | 0.09276257987817 | 0.0856879255230136 | PLTP/APOB/SOAT1/AGTR1/FURIN/ABCA1/PLA2G2A/PCS | 14 | FALSE | FALSE |
| robust_down | BP | GO:0071222 | cellular response to lipopolysaccharide | 37/1829 | 133/10880 | 0.0009449593417737 | 0.09276257987817 | 0.0856879255230136 | RELA/AXL/MALT1/SASH1/TNIP2/TNFRSF1B/PRPF8/RAR | 37 | FALSE | FALSE |
| robust_down | BP | GO:0006612 | protein targeting to membrane | 29/1829 | 97/10880 | 0.0009540882463696 | 0.09276257987817 | 0.0856879255230136 | SEC63/NACA/UBL4A/SSR2/BAG6/NACAD/VPS37C/SLC1A | 29 | FALSE | FALSE |
| robust_down | BP | GO:0001892 | embryonic placenta development | 20/1829 | 59/10880 | 0.0010508017826594 | 0.098802346166651 | 0.0912670614696795 | GATA2/EGFR/HES1/HS6ST1/SNAI1/EPAS1/GGNBP2/NCO | 20 | FALSE | FALSE |
| robust_down | BP | GO:0071398 | cellular response to fatty acid | 12/1829 | 28/10880 | 0.0010545563825278 | 0.098802346166651 | 0.0912670614696795 | PID1/SREBF1/IRS1/JUND/HES1/AKR1C1/PRKCD/ZC3H12 | 12 | FALSE | FALSE |
| robust_down | BP | GO:0001666 | response to hypoxia | 59/1829 | 239/10880 | 0.0010939399357999 | 0.100662008735309 | 0.0929848945429985 | MMP2/JUND/HIF3A/VASN/CREBBP/BIRC2/ADAM15/EP3 | 59 | FALSE | FALSE |
| robust_down | BP | GO:0071219 | cellular response to molecule of bacterial origin | 38/1829 | 139/10880 | 0.001160678474045 | 0.104779552506159 | 0.0967884086802475 | RELA/AXL/MALT1/SASH1/TNIP2/TNFRSF1B/PRPF8/RAR | 38 | FALSE | FALSE |
| robust_down | BP | GO:0006910 | phagocytosis, recognition | 9/1829 | 18/10880 | 0.0011930789611044 | 0.104779552506159 | 0.0967884086802475 | C3/C1R/C1S/TUB/C4A/FCN3/C4B/PLA2G5/CD36 | 9 | FALSE | FALSE |
| robust_down | BP | GO:0006066 | alcohol metabolic process | 60/1829 | 245/10880 | 0.0012287379882954 | 0.104779552506159 | 0.0967884086802475 | SREBF1/PTH1R/GPR146/LSS/APOB/ADH1B/AKR1C1/IP6 | 60 | FALSE | FALSE |
| robust_down | BP | GO:0002237 | response to molecule of bacterial origin | 55/1829 | 221/10880 | 0.0013001079052035 | 0.104779552506159 | 0.0967884086802475 | RELA/JUND/AXL/MALT1/SASH1/THBD/AKAP12/TNIP2/V | 55 | FALSE | FALSE |
| robust_down | BP | GO:0003299 | muscle hypertrophy in response to stress | 11/1829 | 25/10880 | 0.0013092775371739 | 0.104779552506159 | 0.0967884086802475 | ACACB/PPP3CA/KLF15/FOXO1/MYH6/SMAD3/MLIP/ATP | 11 | FALSE | FALSE |
| robust_down | BP | GO:0014887 | cardiac muscle adaptation | 11/1829 | 25/10880 | 0.0013092775371739 | 0.104779552506159 | 0.0967884086802475 | ACACB/PPP3CA/KLF15/FOXO1/MYH6/SMAD3/MLIP/ATP | 11 | FALSE | FALSE |

| set | ONTOLOGY | ID | Description | GeneRatio | BgRatio | pvalue | p.adjust | qvalue | geneID | Count | contains_NPPA | contains_NPPB |
|---|---|---|---|---|---|---|---|---|---|---|---|---|
| robust_down | BP | GO:0014898 | cardiac muscle hypertrophy in response to stress | 11/1829 | 25/10880 | 0.0013092775371739 | 0.104779552506159 | 0.0967884086802475 | ACACB/PPP3CA/KLF15/FOXO1/MYH6/SMAD3/MLIP/ATP | 11 | FALSE | FALSE |
| robust_down | BP | GO:0060674 | placenta blood vessel development | 11/1829 | 25/10880 | 0.0013092775371739 | 0.104779552506159 | 0.0967884086802475 | HES1/HS6ST1/GGNBP2/NSDHL/PKD2/JUNB/PLCD3/PKD1 | 11 | FALSE | FALSE |
| robust_down | BP | GO:2000319 | regulation of T-helper 17 cell differentiation | 8/1829 | 15/10880 | 0.0013216904546672 | 0.104779552506159 | 0.0967884086802475 | BRD2/MALT1/EP300/NFKBIZ/ZC3H12A/JUNB/BRD4/ZBT | 8 | FALSE | FALSE |
| robust_down | BP | GO:2001046 | positive regulation of integrin-mediated signaling pathw | 7/1829 | 12/10880 | 0.0013533162212414 | 0.105661189212986 | 0.0976028062592299 | LIMS2/EMP2/LAMB1/CD63/FLNA/LAMC1/LAMA2 | 7 | FALSE | FALSE |
| robust_down | BP | GO:0046637 | regulation of alpha-beta T cell differentiation | 17/1829 | 48/10880 | 0.0014155708959308 | 0.106880501685076 | 0.0987291263382423 | BRD2/MALT1/EP300/ADA/RARA/NFKBIZ/ANXA1/TGFBR2 | 17 | FALSE | FALSE |
| robust_down | BP | GO:0008544 | epidermis development | 47/1829 | 183/10880 | 0.0014166400194107 | 0.106880501685076 | 0.0987291263382423 | KLF4/RELA/EGFR/SOX18/PTCH1/CD109/MYO7A/HES1/K | 47 | FALSE | FALSE |
| robust_down | BP | GO:0045785 | positive regulation of cell adhesion | 80/1829 | 347/10880 | 0.0014498695698204 | 0.106880501685076 | 0.0987291263382423 | BRD2/RELA/MALT1/LIMS2/HES1/VIT/JUP/FBLN2/EP30 | 80 | FALSE | FALSE |
| robust_down | BP | GO:0001525 | angiogenesis | 94/1829 | 419/10880 | 0.001472877847943 | 0.106880501685076 | 0.0987291263382423 | DCN/GATA2/KLF4/MMP2/RELA/WASF2/HIF3A/SPRY2/S | 94 | FALSE | FALSE |
| robust_down | BP | GO:0072659 | protein localization to plasma membrane | 57/1829 | 232/10880 | 0.0014821224410282 | 0.106880501685076 | 0.0987291263382423 | PID1/TMEM88/PALM/RACK1/EGFR/PTCH1/JUP/CNST/L | 57 | FALSE | FALSE |
| robust_down | BP | GO:0009617 | response to bacterium | 86/1829 | 378/10880 | 0.0014933817429314 | 0.106880501685076 | 0.0987291263382423 | RELA/JUND/AXL/ADAMTS5/MALT1/SASH1/RNASE1/THB | 86 | FALSE | FALSE |
| robust_down | BP | GO:0045604 | regulation of epidermal cell differentiation | 12/1829 | 29/10880 | 0.0015266964051127 | 0.107768035281453 | 0.0995489710731061 | PTCH1/CD109/HES1/KEAP1/NCOA3/MAFF/ZFP36/ERRFI | 12 | FALSE | FALSE |
| robust_down | BP | GO:0010743 | regulation of macrophage derived foam cell differentiati | 10/1829 | 22/10880 | 0.0016050989377612 | 0.111421451427117 | 0.102923754859903 | APOB/CSF1/AGTR1/ABCA1/PLA2G2A/PPARG/NFKBIA/PL | 10 | FALSE | FALSE |
| robust_down | BP | GO:0051591 | response to cAMP | 20/1829 | 61/10880 | 0.0016728419159038 | 0.111421451427117 | 0.102923754859903 | SREBF1/RELA/KDM1A/THBD/BIRC2/CRTC2/AREG/AKAP9 | 20 | FALSE | FALSE |
| robust_down | BP | GO:1902893 | regulation of miRNA transcription | 20/1829 | 61/10880 | 0.0016728419159038 | 0.111421451427117 | 0.102923754859903 | GATA2/SREBF1/KLF4/RELA/EGFR/BMP2/RARA/NFATC4 | 20 | FALSE | FALSE |
| robust_down | BP | GO:1903035 | negative regulation of response to wounding | 20/1829 | 61/10880 | 0.0016728419159038 | 0.111421451427117 | 0.102923754859903 | SERPING1/CD109/THBD/PTPRS/PDGFRA/CERS2/RGMA/ | 20 | FALSE | FALSE |
| robust_down | BP | GO:0002460 | adaptive immune response based on somatic recombina | 50/1829 | 199/10880 | 0.0016950329806373 | 0.111421451427117 | 0.102923754859903 | BRD2/STAT6/MALT1/ICAM1/C3/CTSH/C1R/EP300/MSH6 | 50 | FALSE | FALSE |
| robust_down | BP | GO:0051345 | positive regulation of hydrolase activity | 26/1829 | 87/10880 | 0.0017192524866705 | 0.111421451427117 | 0.102923754859903 | TBC1D2/RACK1/PLXNB1/WRN/BMP2/EPHA2/SYDE2/VSI | 26 | FALSE | FALSE |
| robust_down | BP | GO:0008203 | cholesterol metabolic process | 30/1829 | 105/10880 | 0.0017514336436243 | 0.111421451427117 | 0.102923754859903 | SREBF1/GPR146/LSS/APOB/TSKU/ACADVL/DHCR7/SOAT | 30 | FALSE | FALSE |
| robust_down | BP | GO:0008286 | insulin receptor signaling pathway | 30/1829 | 105/10880 | 0.0017514336436243 | 0.111421451427117 | 0.102923754859903 | PID1/TNS2/SREBF1/IRS1/RELA/IRS2/EIF4EBP2/FOXO4/ | 30 | FALSE | FALSE |
| robust_down | BP | GO:0042698 | ovulation cycle | 16/1829 | 45/10880 | 0.0018487041442362 | 0.113945641656729 | 0.10525543455968 | MMP2/AXL/SERPINF1/PDGFRA/NCOA1/EGR1/SIRT1/NP | 16 | FALSE | FALSE |
| robust_down | BP | GO:1902895 | positive regulation of miRNA transcription | 16/1829 | 45/10880 | 0.0018487041442362 | 0.113945641656729 | 0.10525543455968 | GATA2/SREBF1/KLF4/RELA/EGFR/BMP2/EGR1/FOS/SM | 16 | FALSE | FALSE |
| robust_down | BP | GO:0071404 | cellular response to low-density lipoprotein particle stim | 11/1829 | 26/10880 | 0.0019282743451945 | 0.113945641656729 | 0.10525543455968 | RXRA/NPC1/FUT1/LDLR/ABCA1/PPARG/CD9/MIA3/TLR4 | 11 | FALSE | FALSE |
| robust_down | BP | GO:0034368 | protein-lipid complex remodeling | 9/1829 | 19/10880 | 0.001931162731569 | 0.113945641656729 | 0.10525543455968 | PLTP/APOB/AGTR1/FURIN/PLA2G2A/PCSK6/GPIHBP1/P | 9 | FALSE | FALSE |
| robust_down | BP | GO:0034369 | plasma lipoprotein particle remodeling | 9/1829 | 19/10880 | 0.001931162731569 | 0.113945641656729 | 0.10525543455968 | PLTP/APOB/AGTR1/FURIN/PLA2G2A/PCSK6/GPIHBP1/P | 9 | FALSE | FALSE |
| robust_down | BP | GO:0033500 | carbohydrate homeostasis | 45/1829 | 176/10880 | 0.0019458987901789 | 0.113945641656729 | 0.10525543455968 | IRS1/RACK1/PTCH1/IRS2/PIM3/ICAM1/JAGN1/RPH3AL | 45 | FALSE | FALSE |
| robust_down | BP | GO:0042593 | glucose homeostasis | 45/1829 | 176/10880 | 0.0019458987901789 | 0.113945641656729 | 0.10525543455968 | IRS1/RACK1/PTCH1/IRS2/PIM3/ICAM1/JAGN1/RPH3AL | 45 | FALSE | FALSE |
| robust_down | BP | GO:0032496 | response to lipopolysaccharide | 52/1829 | 211/10880 | 0.0021746312127176 | 0.125908703810494 | 0.116306118792538 | RELA/JUND/AXL/MALT1/SASH1/THBD/AKAP12/TNIP2/V | 52 | FALSE | FALSE |
| robust_down | BP | GO:0033194 | response to hydroperoxide | 8/1829 | 16/10880 | 0.0022561469749824 | 0.129176948467609 | 0.119325106676852 | SP1/OXR1/MT-ND1/MGST1/PRKCD/PRKD1/CD36/CD38 | 8 | FALSE | FALSE |
| robust_down | BP | GO:0031667 | response to nutrient levels | 88/1829 | 394/10880 | 0.0023528190239435 | 0.130997482879234 | 0.121006795751049 | CADPS2/SREBF1/RELA/KLF10/SP1/RIPOR1/WRN/CREBB | 88 | FALSE | FALSE |
| robust_down | BP | GO:1990778 | protein localization to cell periphery | 66/1829 | 282/10880 | 0.0024643640473623 | 0.130997482879234 | 0.121006795751049 | PID1/TMEM88/GPSM2/PALM/RACK1/EGFR/WDR19/PTC | 66 | FALSE | FALSE |
| robust_down | BP | GO:0070482 | response to oxygen levels | 64/1829 | 272/10880 | 0.0024824938014989 | 0.130997482879234 | 0.121006795751049 | MMP2/JUND/HIF3A/VASN/CREBBP/BIRC2/ADAM15/LPA | 64 | FALSE | FALSE |
| robust_down | BP | GO:0002696 | positive regulation of leukocyte activation | 57/1829 | 237/10880 | 0.0024884856260846 | 0.130997482879234 | 0.121006795751049 | BRD2/JUND/STAT6/AXL/MALT1/IRS2/HES1/EP300/TNIP | 57 | FALSE | FALSE |
| robust_down | BP | GO:0036293 | response to decreased oxygen levels | 60/1829 | 252/10880 | 0.002498179874664 | 0.130997482879234 | 0.121006795751049 | MMP2/JUND/HIF3A/VASN/CREBBP/BIRC2/ADAM15/EP3 | 60 | FALSE | FALSE |
| robust_down | BP | GO:0001833 | inner cell mass cell proliferation | 6/1829 | 10/10880 | 0.0025397694745596 | 0.130997482879234 | 0.121006795751049 | PALB2/INTS1/ZPR1/PELO/TAF8/NDEL1 | 6 | FALSE | FALSE |
| robust_down | BP | GO:0061469 | regulation of type B pancreatic cell proliferation | 6/1829 | 10/10880 | 0.0025397694745596 | 0.130997482879234 | 0.121006795751049 | NUPR1/IRS2/SGPP2/NR4A1/NR1D1/ERRFI1 | 6 | FALSE | FALSE |
| robust_down | BP | GO:0099159 | regulation of modification of postsynaptic structure | 6/1829 | 10/10880 | 0.0025397694745596 | 0.130997482879234 | 0.121006795751049 | CYFIP1/BAIAP2/AGAP1/RHOB/STRN4/RHOA | 6 | FALSE | FALSE |
| robust_down | BP | GO:1990839 | response to endothelin | 6/1829 | 10/10880 | 0.0025397694745596 | 0.130997482879234 | 0.121006795751049 | KLF3/KLF4/IRS2/KLF15/KLF11/PRKD1 | 6 | FALSE | FALSE |
| robust_down | BP | GO:0002694 | regulation of leukocyte activation | 82/1829 | 364/10880 | 0.0025421595746018 | 0.130997482879234 | 0.121006795751049 | BRD2/JUND/ZFP36L2/STAT6/AXL/MALT1/IRS2/CALHM2 | 82 | FALSE | FALSE |
| robust_down | BP | GO:0002252 | immune effector process | 84/1829 | 375/10880 | 0.002682367478898 | 0.133600772000436 | 0.123411541766364 | GATA2/BRD2/SERPING1/STAT6/AXL/MALT1/PHF14/ICAM | 84 | FALSE | FALSE |
| robust_down | BP | GO:0002224 | toll-like receptor signaling pathway | 19/1829 | 59/10880 | 0.0027269008514847 | 0.133600772000436 | 0.123411541766364 | RELA/BIRC2/BIRC3/LGR4/NFKBIZ/BCL10/DDX39A/PDPK | 19 | FALSE | FALSE |
| robust_down | BP | GO:0002250 | adaptive immune response | 62/1829 | 263/10880 | 0.0027412667603472 | 0.133600772000436 | 0.123411541766364 | BRD2/STAT6/MALT1/LILRB5/ICAM1/C3/MCOLN1/CTSH/ | 62 | FALSE | FALSE |
| robust_down | BP | GO:0045622 | regulation of T-helper cell differentiation | 11/1829 | 27/10880 | 0.0027656651348176 | 0.133600772000436 | 0.123411541766364 | BRD2/MALT1/EP300/RARA/NFKBIZ/ANXA1/ZC3H12A/JU | 11 | FALSE | FALSE |
| robust_down | BP | GO:0055094 | response to lipoprotein particle | 11/1829 | 27/10880 | 0.0027656651348176 | 0.133600772000436 | 0.123411541766364 | RXRA/NPC1/FUT1/LDLR/ABCA1/PPARG/CD9/MIA3/TLR4 | 11 | FALSE | FALSE |
| robust_down | BP | GO:0051222 | positive regulation of protein transport | 45/1829 | 179/10880 | 0.0027740486670782 | 0.133600772000436 | 0.123411541766364 | RACK1/NLGN2/IRS2/RIPOR1/JUP/CNST/RXRA/DOC2B/E | 45 | FALSE | FALSE |
| robust_down | BP | GO:2000628 | regulation of miRNA metabolic process | 22/1829 | 72/10880 | 0.0027766914769014 | 0.133600772000436 | 0.123411541766364 | GATA2/SREBF1/KLF4/RELA/EGFR/BMP2/RARA/NFATC4 | 22 | FALSE | FALSE |
| robust_down | BP | GO:0051223 | regulation of protein transport | 73/1829 | 319/10880 | 0.002800093804783 | 0.133600772000436 | 0.123411541766364 | SREBF1/IRS1/RACK1/NLGN2/IRS2/PIM3/RIPOR1/JUP/ | 73 | FALSE | FALSE |
| robust_down | BP | GO:0061008 | hepaticobiliary system development | 31/1829 | 113/10880 | 0.0029784424845051 | 0.139962990505663 | 0.12928853770754 | RELA/PTCH1/LIMS2/HES1/SEC63/ADA/TGFBR3/MPST/S | 31 | FALSE | FALSE |
| robust_down | BP | GO:2000316 | regulation of T-helper 17 type immune response | 9/1829 | 20/10880 | 0.0029924017938239 | 0.139962990505663 | 0.12928853770754 | BRD2/MALT1/EP300/NFKBIZ/ZC3H12A/JUNB/IL27RA/BR | 9 | FALSE | FALSE |
| robust_down | BP | GO:0010594 | regulation of endothelial cell migration | 38/1829 | 146/10880 | 0.0030149217826758 | 0.139962990505663 | 0.12928853770754 | DCN/GATA2/KLF4/SASH1/SP1/JUP/ANXA3/TEK/TGFBR | 38 | FALSE | FALSE |
| robust_down | BP | GO:0043370 | regulation of CD4-positive, alpha-beta T cell differentiati | 13/1829 | 35/10880 | 0.0031173961488177 | 0.143428056739801 | 0.132489336324753 | BRD2/MALT1/EP300/RARA/NFKBIZ/ANXA1/ZC3H12A/JU | 13 | FALSE | FALSE |
| robust_down | BP | GO:1904951 | positive regulation of establishment of protein localizati | 57/1829 | 240/10880 | 0.0033432994041021 | 0.149809324698904 | 0.138383928889342 | RACK1/NLGN2/IRS2/CORO2B/RIPOR1/JUP/CNST/RXRA/ | 57 | FALSE | FALSE |
| robust_down | BP | GO:1900076 | regulation of cellular response to insulin stimulus | 19/1829 | 60/10880 | 0.0033737083136563 | 0.149809324698904 | 0.138383928889342 | PID1/TNS2/IRS1/RELA/KBTBD2/SLC27A4/ECHDC3/PIP4 | 19 | FALSE | FALSE |
| robust_down | BP | GO:0070201 | regulation of establishment of protein localization | 88/1829 | 399/10880 | 0.0034304010677695 | 0.149809324698904 | 0.138383928889342 | SREBF1/IRS1/RACK1/NLGN2/IRS2/PIM3/CORO2B/RIPO | 88 | FALSE | FALSE |
| robust_down | BP | GO:0035710 | CD4-positive, alpha-beta T cell activation | 24/1829 | 82/10880 | 0.0034346568320657 | 0.149809324698904 | 0.138383928889342 | BRD2/STAT6/MALT1/EP300/RARA/NFKBIZ/ANXA1/BCL3/ | 24 | FALSE | FALSE |
| robust_down | BP | GO:0003272 | endocardial cushion formation | 10/1829 | 24/10880 | 0.0035256195990969 | 0.149809324698904 | 0.138383928889342 | SNAI1/BMP2/TBX3/TGFBR2/MSX1/ENG/SMAD4/TGFBR1 | 10 | FALSE | FALSE |
| robust_down | BP | GO:0048701 | embryonic cranial skeleton morphogenesis | 10/1829 | 24/10880 | 0.0035256195990969 | 0.149809324698904 | 0.138383928889342 | WDR19/PDGFRA/TGFBR2/SMAD3/MMP14/SLC39A1/MT | 10 | FALSE | FALSE |
| robust_down | BP | GO:0072539 | T-helper 17 cell differentiation | 10/1829 | 24/10880 | 0.0035256195990969 | 0.149809324698904 | 0.138383928889342 | BRD2/MALT1/EP300/NFKBIZ/ZC3H12A/JUNB/BRD4/ROR | 10 | FALSE | FALSE |
| robust_down | BP | GO:0072657 | protein localization to membrane | 80/1829 | 358/10880 | 0.003572855310844 | 0.149809324698904 | 0.138383928889342 | GSN/NMT2/PID1/TMEM88/GPSM2/PALM/MUSK/RACK1 | 80 | FALSE | FALSE |
| robust_down | BP | GO:0032526 | response to retinoic acid | 21/1829 | 69/10880 | 0.0036114499202886 | 0.149809324698904 | 0.138383928889342 | SREBF1/ASXL1/KLF4/MMP2/PTCH1/CTSH/RXRA/SERPIN | 21 | FALSE | FALSE |
| robust_down | BP | GO:0046634 | regulation of alpha-beta T cell activation | 21/1829 | 69/10880 | 0.0036114499202886 | 0.149809324698904 | 0.138383928889342 | BRD2/MALT1/EP300/ADA/RARA/NFKBIZ/ANXA1/CD55/T | 21 | FALSE | FALSE |
| robust_down | BP | GO:0060216 | definitive hemopoiesis | 8/1829 | 17/10880 | 0.0036389468953246 | 0.149809324698904 | 0.138383928889342 | GATA2/ZFP36L2/TEK/TGFBR3/SENP1/MFAP5/SP3/BCR | 8 | FALSE | FALSE |
| robust_down | BP | GO:0071333 | cellular response to glucose stimulus | 27/1829 | 96/10880 | 0.0036909898672755 | 0.149809324698904 | 0.138383928889342 | RACK1/IRS2/PIM3/ICAM1/JAGN1/UNC13B/SERPINF1/S | 27 | FALSE | FALSE |

| set | ONTOLOGY | ID | Description | GeneRatio | BgRatio | pvalue | p.adjust | qvalue | geneID | Count | contains_NPPA | contains_NPPB |
|---|---|---|---|---|---|---|---|---|---|---|---|---|
| robust_down | BP | GO:0016064 | immunoglobulin mediated immune response | 23/1829 | 78/10880 | 0.0037253709972096 | 0.149809324698904 | 0.138383928889342 | STAT6/C3/C1R/MSH6/NFKBIZ/C1S/BCL3/CD55/RIF1/PRK | 23 | FALSE | FALSE |
| robust_down | BP | GO:0019724 | B cell mediated immunity | 23/1829 | 78/10880 | 0.0037253709972096 | 0.149809324698904 | 0.138383928889342 | STAT6/C3/C1R/MSH6/NFKBIZ/C1S/BCL3/CD55/RIF1/PRK | 23 | FALSE | FALSE |
| robust_down | BP | GO:0010586 | miRNA metabolic process | 25/1829 | 87/10880 | 0.0037437776512395 | 0.149809324698904 | 0.138383928889342 | GATA2/SREBF1/KLF4/RELA/EGFR/BMP2/RARA/SND1/D | 25 | FALSE | FALSE |
| robust_down | BP | GO:0001656 | metanephros development | 17/1829 | 52/10880 | 0.003750320761917 | 0.149809324698904 | 0.138383928889342 | PTCH1/HES1/CTSH/LGR4/PDGFRB/SOX17/PDGFRA/EGR1 | 17 | FALSE | FALSE |
| robust_down | BP | GO:2000630 | positive regulation of miRNA metabolic process | 17/1829 | 52/10880 | 0.003750320761917 | 0.149809324698904 | 0.138383928889342 | GATA2/SREBF1/KLF4/RELA/EGFR/BMP2/EGR1/FOS/ZC | 17 | FALSE | FALSE |
| robust_down | BP | GO:0001889 | liver development | 30/1829 | 110/10880 | 0.0037882546751413 | 0.150160587238486 | 0.138708401951328 | RELA/PTCH1/LIMS2/HES1/SEC63/ADA/TGFBR3/MPST/I | 30 | FALSE | FALSE |
| robust_down | BP | GO:0051647 | nucleus localization | 11/1829 | 28/10880 | 0.0038728531510052 | 0.152342078527709 | 0.140723519074693 | SYNE3/TMEM201/CLMN/TACC1/SIRT1/SUN2/NTN1/TLK | 11 | FALSE | FALSE |
| robust_down | BP | GO:0050867 | positive regulation of cell activation | 58/1829 | 247/10880 | 0.0040326572051625 | 0.154086838730089 | 0.142335212954633 | BRD2/JUND/STAT6/AXL/MALT1/IRS2/HES1/EP300/TNIP | 58 | FALSE | FALSE |
| robust_down | BP | GO:0051090 | regulation of DNA-binding transcription factor activity | 35/1829 | 134/10880 | 0.0040455652442272 | 0.154086838730089 | 0.142335212954633 | RELA/NUPR1/ID1/ANXA3/EP300/PBX1/RIPK1/RPS6KA5/ | 35 | FALSE | FALSE |
| robust_down | BP | GO:0030149 | sphingolipid catabolic process | 12/1829 | 32/10880 | 0.0040667203701323 | 0.154086838730089 | 0.142335212954633 | SMPD4/SGPP2/ACER3/GLA/PLPP3/PRKCD/ETNPPL/ACER | 12 | FALSE | FALSE |
| robust_down | BP | GO:0042307 | positive regulation of protein import into nucleus | 12/1829 | 32/10880 | 0.0040667203701323 | 0.154086838730089 | 0.142335212954633 | JUP/EP300/PRKCD/ZC3H12A/SMAD3/HYAL2/PSEN1/ZPR | 12 | FALSE | FALSE |
| robust_down | BP | GO:0071827 | plasma lipoprotein particle organization | 12/1829 | 32/10880 | 0.0040667203701323 | 0.154086838730089 | 0.142335212954633 | PLTP/APOB/SOAT1/AGTR1/FURIN/ABCA1/PLA2G2A/PCS | 12 | FALSE | FALSE |
| robust_down | BP | GO:0046466 | membrane lipid catabolic process | 13/1829 | 36/10880 | 0.0041407409732797 | 0.15543366937449 | 0.143579325872807 | SMPD4/SGPP2/ACER3/GLA/PLPP3/PRKCD/NAGA/ETNPP | 13 | FALSE | FALSE |
| robust_down | BP | GO:0043534 | blood vessel endothelial cell migration | 29/1829 | 106/10880 | 0.0041625939013544 | 0.15543366937449 | 0.143579325872807 | GATA2/KLF4/SOX18/ID1/SP1/JUP/TGFBR3/EMP2/MMR | 29 | FALSE | FALSE |
| robust_down | BP | GO:0007169 | cell surface receptor protein tyrosine kinase signaling p | 104/1829 | 486/10880 | 0.0042004199965882 | 0.155717728362729 | 0.143841720746476 | DCN/PID1/TNS2/SREBF1/IRS1/GFRA1/GPRC5A/MMP2/R | 104 | FALSE | FALSE |
| robust_down | BP | GO:0045624 | positive regulation of T-helper cell differentiation | 7/1829 | 14/10880 | 0.0042936246202655 | 0.156915231689562 | 0.144947894982014 | BRD2/MALT1/EP300/RARA/NFKBIZ/ANXA1/BRD4 | 7 | FALSE | FALSE |
| robust_down | BP | GO:1903054 | negative regulation of extracellular matrix organization | 7/1829 | 14/10880 | 0.0042936246202655 | 0.156915231689562 | 0.144947894982014 | TIMP3/TNFRSF1B/TGFBR3/CST3/DPP4/PPARG/TNFRSF1 | 7 | FALSE | FALSE |
| robust_down | BP | GO:0048872 | homeostasis of number of cells | 61/1829 | 263/10880 | 0.004352471149625 | 0.157035435045653 | 0.145058930878577 | CADPS2/GATA2/ASXL1/AXL/ADA/CSF1/KLF13/LGR4/TG | 61 | FALSE | FALSE |
| robust_down | BP | GO:0046683 | response to organophosphorus | 25/1829 | 88/10880 | 0.0044128789023558 | 0.157035435045653 | 0.145058930878577 | SREBF1/RELA/KDM1A/THBD/BIRC2/LPAR1/CRTC2/AREG | 25 | FALSE | FALSE |
| robust_down | BP | GO:0043372 | positive regulation of CD4-positive, alpha-beta T cell diff | 9/1829 | 21/10880 | 0.0044647162693892 | 0.157035435045653 | 0.145058930878577 | BRD2/MALT1/EP300/RARA/NFKBIZ/ANXA1/BRD4/NCKA[illegible] | 9 | FALSE | FALSE |
| robust_down | BP | GO:1902275 | regulation of chromatin organization | 9/1829 | 21/10880 | 0.0044647162693892 | 0.157035435045653 | 0.145058930878577 | KDM1A/SETD1A/SETD5/CDK2/HNRNPU/PHF2/TLK2/SSR[illegible] | 9 | FALSE | FALSE |
| robust_down | BP | GO:2001044 | regulation of integrin-mediated signaling pathway | 9/1829 | 21/10880 | 0.0044647162693892 | 0.157035435045653 | 0.145058930878577 | LIMS2/EMP2/LAMB1/CD63/PRKD1/FLNA/TIMP1/LAMC1 | 9 | FALSE | FALSE |
| robust_down | BP | GO:0051251 | positive regulation of lymphocyte activation | 53/1829 | 223/10880 | 0.0044797611006619 | 0.157035435045653 | 0.145058930878577 | BRD2/STAT6/AXL/MALT1/IRS2/HES1/EP300/TNIP2/VC | 53 | FALSE | FALSE |
| robust_down | BP | GO:0061515 | myeloid cell development | 20/1829 | 66/10880 | 0.0046994592454798 | 0.16350811251632 | 0.151037961493825 | WASF2/ZNF385A/EP300/PTBP3/RAC1/TMOD3/ANXA2/A | 20 | FALSE | FALSE |
| robust_down | BP | GO:0001824 | blastocyst development | 26/1829 | 93/10880 | 0.0047278689627268 | 0.16350811251632 | 0.151037961493825 | MXI1/KLF4/RBBP8/ADA/HCFC1/SOX17/WDR74/PPP1CC/ | 26 | FALSE | FALSE |
| robust_down | BP | GO:0072224 | metanephric glomerulus development | 6/1829 | 11/10880 | 0.0047960788896387 | 0.164761296788724 | 0.15219557009787 | LGR4/PDGFRB/PDGFRA/EGR1/OSR1/PDGFB | 6 | FALSE | FALSE |
| robust_down | BP | GO:0048511 | rhythmic process | 52/1829 | 219/10880 | 0.0049388722815433 | 0.167969223880933 | 0.155158840611924 | SREBF1/MMP2/JUND/RACK1/KLF10/AXL/ID1/SP1/CRE | 52 | FALSE | FALSE |
| robust_down | BP | GO:0051249 | regulation of lymphocyte activation | 73/1829 | 326/10880 | 0.0049546520531538 | 0.167969223880933 | 0.155158840611924 | BRD2/ZFP36L2/STAT6/AXL/MALT1/IRS2/LRRC32/HES1 | 73 | FALSE | FALSE |
| robust_down | BP | GO:0016125 | sterol metabolic process | 30/1829 | 112/10880 | 0.0050379644686878 | 0.168575525371094 | 0.155718901759443 | SREBF1/GPR146/LSS/APOB/TSKU/ACADVL/DHCR7/SOAT | 30 | FALSE | FALSE |
| robust_down | BP | GO:1902652 | secondary alcohol metabolic process | 30/1829 | 112/10880 | 0.0050379644686878 | 0.168575525371094 | 0.155718901759443 | SREBF1/GPR146/LSS/APOB/TSKU/ACADVL/DHCR7/SOAT | 30 | FALSE | FALSE |
| robust_down | BP | GO:0006956 | complement activation | 11/1829 | 29/10880 | 0.0053066156068283 | 0.174344948632786 | 0.161048312728907 | SERPING1/C3/C1R/C1S/CD55/C7/CFH/C1RL/C4A/FCN3/ | 11 | FALSE | FALSE |
| robust_down | BP | GO:0015909 | long-chain fatty acid transport | 14/1829 | 41/10880 | 0.0053118876257223 | 0.174344948632786 | 0.161048312728907 | IRS2/SLC27A4/ACSL1/ANXA1/TMEM135/PLIN2/SLC25A | 14 | FALSE | FALSE |
| robust_down | BP | GO:0120163 | negative regulation of cold-induced thermogenesis | 14/1829 | 41/10880 | 0.0053118876257223 | 0.174344948632786 | 0.161048312728907 | ADAMTS5/ID1/IP6K1/ATF4/LGR4/RHEB/NR1D1/NRDC/IL | 14 | FALSE | FALSE |
| robust_down | BP | GO:0043542 | endothelial cell migration | 47/1829 | 195/10880 | 0.0054218436025292 | 0.174863196861557 | 0.161527036107318 | DCN/GATA2/KLF4/SOX18/SASH1/ID1/SP1/JUP/ANXA3 | 47 | FALSE | FALSE |
| robust_down | BP | GO:0003203 | endocardial cushion morphogenesis | 12/1829 | 33/10880 | 0.005429480205288 | 0.174863196861557 | 0.161527036107318 | ADAMTS5/SNAI1/BMP2/TBX3/TGFBR2/ACVRL1/MSX1/E | 12 | FALSE | FALSE |
| robust_down | BP | GO:0050819 | negative regulation of coagulation | 12/1829 | 33/10880 | 0.005429480205288 | 0.174863196861557 | 0.161527036107318 | SERPING1/PROCR/THBD/PDGFRA/ANXA2/TFPI/PRKCD/ | 12 | FALSE | FALSE |
| robust_down | BP | GO:1903076 | regulation of protein localization to plasma membrane | 26/1829 | 94/10880 | 0.0055145866282787 | 0.176501024195778 | 0.16303995248824 | PID1/RACK1/EGFR/CNST/STX8/WNK3/PPP2R5A/EPHA2 | 26 | FALSE | FALSE |
| robust_down | BP | GO:0042953 | lipoprotein transport | 8/1829 | 18/10880 | 0.0055956412427007 | 0.177989748911339 | 0.164415137748491 | APOB/RXRA/PREB/PPARG/MIA3/SURF4/UNC119B/CD36 | 8 | FALSE | FALSE |
| robust_down | BP | GO:0010631 | epithelial cell migration | 22/1829 | 76/10880 | 0.0057329075837788 | 0.178244850937501 | 0.164650784099069 | SASH1/IRS2/CTSH/PTPN23/SNAI1/TGFBR2/DAAM2/PKN | 22 | FALSE | FALSE |
| robust_down | BP | GO:0090132 | epithelium migration | 22/1829 | 76/10880 | 0.0057329075837788 | 0.178244850937501 | 0.164650784099069 | SASH1/IRS2/CTSH/PTPN23/SNAI1/TGFBR2/DAAM2/PKN | 22 | FALSE | FALSE |
| robust_down | BP | GO:0097006 | regulation of plasma lipoprotein particle levels | 17/1829 | 54/10880 | 0.0057746701832327 | 0.178244850937501 | 0.164650784099069 | PLTP/APOB/SOAT1/AGTR1/ANXA2/MYLIP/LDLR/FURIN/ | 17 | FALSE | FALSE |
| robust_down | BP | GO:0048732 | gland development | 67/1829 | 297/10880 | 0.0057821617953897 | 0.178244850937501 | 0.164650784099069 | GATA2/ASXL1/MMP2/RELA/STAT6/EGFR/PTCH1/IRS2/L | 67 | FALSE | FALSE |
| robust_down | BP | GO:0008360 | regulation of cell shape | 30/1829 | 113/10880 | 0.0057823700051394 | 0.178244850937501 | 0.164650784099069 | PALM/SYNE3/EPS8/CDC42EP2/CYFIP1/PLXNB1/FMNL2/ | 30 | FALSE | FALSE |
| robust_down | BP | GO:0071331 | cellular response to hexose stimulus | 27/1829 | 99/10880 | 0.0058258496557634 | 0.178244850937501 | 0.164650784099069 | RACK1/IRS2/PIM3/ICAM1/JAGN1/UNC13B/SERPINF1/S | 27 | FALSE | FALSE |
| robust_down | BP | GO:0048562 | embryonic organ morphogenesis | 42/1829 | 171/10880 | 0.0058457946455341 | 0.178244850937501 | 0.164650784099069 | GATA2/SPRY2/SOX18/WDR19/MYO7A/HES1/SOX17/PD[illegible] | 42 | FALSE | FALSE |
| robust_down | BP | GO:0071383 | cellular response to steroid hormone stimulus | 43/1829 | 176/10880 | 0.0058932384951472 | 0.178634458620552 | 0.165010677864124 | ZFP36L2/KDM1A/RXRA/EP300/SERPINF1/ANXA1/ZMIZ1 | 43 | FALSE | FALSE |
| robust_down | BP | GO:0001818 | negative regulation of cytokine production | 48/1829 | 201/10880 | 0.0060070993213701 | 0.181020952064448 | 0.167215162396036 | KLF4/RELA/MORC3/AXL/LRRC32/PTPRS/GPATCH3/UFD1 | 48 | FALSE | FALSE |
| robust_down | BP | GO:0002064 | epithelial cell development | 38/1829 | 152/10880 | 0.0062371158850461 | 0.185902319014442 | 0.171724245780854 | GATA2/ASXL1/SOX18/ID1/ICAM1/PTPRS/HSD17B4/ATF | 38 | FALSE | FALSE |
| robust_down | BP | GO:0090316 | positive regulation of intracellular protein transport | 21/1829 | 72/10880 | 0.0062412383445562 | 0.185902319014442 | 0.171724245780854 | RIPOR1/JUP/EP300/PRKCD/ZC3H12A/SMAD3/EDEM2/H | 21 | FALSE | FALSE |
| robust_down | BP | GO:0072210 | metanephric nephron development | 9/1829 | 22/10880 | 0.0064444513451316 | 0.190852056215306 | 0.176296485073716 | HES1/LGR4/PDGFRB/PDGFRA/EGR1/OSR1/PKD2/PDGFB | 9 | FALSE | FALSE |
| robust_down | BP | GO:0002443 | leukocyte mediated immunity | 52/1829 | 222/10880 | 0.006564834728045 | 0.192993717880907 | 0.178274810229598 | GATA2/STAT6/MALT1/ICAM1/C3/CTSH/C1R/ANXA3/JAG | 52 | FALSE | FALSE |
| robust_down | BP | GO:0030216 | keratinocyte differentiation | 18/1829 | 59/10880 | 0.0065916736555481 | 0.192993717880907 | 0.178274810229598 | CD109/PPP3CA/NFKBIZ/ANXA1/NCOA3/MAFB/PPL/EPH[illegible] | 18 | FALSE | FALSE |
| robust_down | BP | GO:0002521 | leukocyte differentiation | 90/1829 | 419/10880 | 0.0066744113973775 | 0.193834979312045 | 0.179051911803868 | GATA2/LTBR/BRD2/ZFP36L2/STAT6/KLF10/AXL/MALT1 | 90 | FALSE | FALSE |
| robust_down | BP | GO:0045598 | regulation of fat cell differentiation | 27/1829 | 100/10880 | 0.006733254666574 | 0.193834979312045 | 0.179051911803868 | GATA2/ASXL1/ZFP36L2/ZNF385A/HES1/JDP2/BMP2/FO | 27 | FALSE | FALSE |
| robust_down | BP | GO:0071326 | cellular response to monosaccharide stimulus | 27/1829 | 100/10880 | 0.006733254666574 | 0.193834979312045 | 0.179051911803868 | RACK1/IRS2/PIM3/ICAM1/JAGN1/UNC13B/SERPINF1/S | 27 | FALSE | FALSE |
| robust_down | BP | GO:0015810 | aspartate transmembrane transport | 7/1829 | 15/10880 | 0.006894067015164 | 0.197152003966899 | 0.182115959418288 | SLC1A5/SLC25A13/SLC1A1/LRRC8A/LRRC8C/SLC25A12/S | 7 | FALSE | FALSE |
| robust_down | BP | GO:0032367 | intracellular cholesterol transport | 10/1829 | 26/10880 | 0.0069249976165357 | 0.197152003966899 | 0.182115959418288 | NPC1/SERAC1/SYT7/ANXA2/LDLR/VPS53/ABCA1/VPS54 | 10 | FALSE | FALSE |
| robust_down | BP | GO:0014888 | striated muscle adaptation | 13/1829 | 38/10880 | 0.0069932979208708 | 0.19751879752232 | 0.182454779003734 | GSN/ACACB/PPP3CA/KLF15/GTF2IRD1/FOXO1/MYH6/S | 13 | FALSE | FALSE |
| robust_down | BP | GO:0051180 | vitamin transport | 11/1829 | 30/10880 | 0.0071283449242333 | 0.19751879752232 | 0.182454779003734 | SLC5A6/CD320/SLC2A8/TCN2/FOLR2/SLC2A9/SLC25A32/ | 11 | FALSE | FALSE |
| robust_down | BP | GO:0045682 | regulation of epidermis development | 12/1829 | 34/10880 | 0.0071312025217979 | 0.19751879752232 | 0.182454779003734 | PTCH1/CD109/HES1/KEAP1/NCOA3/MAFF/ZFP36/ERRFI | 12 | FALSE | FALSE |
| robust_down | BP | GO:0046638 | positive regulation of alpha-beta T cell differentiation | 12/1829 | 34/10880 | 0.0071312025217979 | 0.19751879752232 | 0.182454779003734 | BRD2/MALT1/EP300/ADA/RARA/NFKBIZ/ANXA1/TGFBR | 12 | FALSE | FALSE |
| robust_down | BP | GO:0048705 | skeletal system morphogenesis | 33/1829 | 129/10880 | 0.007206197153929 | 0.19751879752232 | 0.182454779003734 | MMP2/WDR19/SKI/LAMA5/PDGFRA/RARA/TSKU/THRA/ | 33 | FALSE | FALSE |

| set | ONTOLOGY | ID | Description | GeneRatio | BgRatio | pvalue | p.adjust | qvalue | geneID | Count | contains_NPPA | contains_NPPB |
|---|---|---|---|---|---|---|---|---|---|---|---|---|
| robust_down | BP | GO:1902107 | positive regulation of leukocyte differentiation | 33/1829 | 129/10880 | 0.007206197153929 | 0.19751879752232 | 0.182454779003734 | BRD2/KLF10/AXL/MALT1/CTNNBIP1/EP300/RIPK1/ADA | 33 | FALSE | FALSE |
| robust_down | BP | GO:1903708 | positive regulation of hemopoiesis | 33/1829 | 129/10880 | 0.007206197153929 | 0.19751879752232 | 0.182454779003734 | BRD2/KLF10/AXL/MALT1/CTNNBIP1/EP300/RIPK1/ADA | 33 | FALSE | FALSE |
| robust_down | BP | GO:0046651 | lymphocyte proliferation | 43/1829 | 178/10880 | 0.0072687535199944 | 0.198179295706516 | 0.183064903466527 | MALT1/IRS2/LRRC32/HES1/VCAM1/ADA/TNFRSF1B/ELF | 43 | FALSE | FALSE |
| robust_down | BP | GO:0001667 | ameboidal-type cell migration | 46/1829 | 193/10880 | 0.0073128565413672 | 0.198332367145606 | 0.183206300720568 | MMP2/WASF2/SASH1/IRS2/CTSH/AKAP12/LAMA5/PTPN | 46 | FALSE | FALSE |
| robust_down | BP | GO:0032944 | regulation of mononuclear cell proliferation | 36/1829 | 144/10880 | 0.0076201016613084 | 0.205432731775173 | 0.189765147147258 | IRS2/LRRC32/HES1/VCAM1/ADA/CSF1/TNFRSF1B/PPP3 | 36 | FALSE | FALSE |
| robust_down | BP | GO:1903037 | regulation of leukocyte cell-cell adhesion | 56/1829 | 244/10880 | 0.0076543924899734 | 0.205432731775173 | 0.189765147147258 | BRD2/KLF4/RELA/MALT1/LRRC32/HES1/EP300/VCAM1/ | 56 | FALSE | FALSE |
| robust_down | BP | GO:0007188 | adenylate cyclase-modulating G protein-coupled recepto | 31/1829 | 120/10880 | 0.0077685884555255 | 0.206638214785039 | 0.190878692485307 | PTH1R/WASF2/GRK5/PALM/GPR146/RACK1/LPAR1/AKA | 31 | FALSE | FALSE |
| robust_down | BP | GO:0015850 | organic hydroxy compound transport | 38/1829 | 154/10880 | 0.0078118079251354 | 0.206638214785039 | 0.190878692485307 | PTCH1/PLTP/APOB/AKR1C1/RXRA/ACACB/SLC10A3/TSK | 38 | FALSE | FALSE |
| robust_down | BP | GO:0032943 | mononuclear cell proliferation | 44/1829 | 184/10880 | 0.0080655994543404 | 0.206638214785039 | 0.190878692485307 | MALT1/IRS2/LRRC32/HES1/VCAM1/ADA/CSF1/TNFRSF1 | 44 | FALSE | FALSE |
| robust_down | BP | GO:0071347 | cellular response to interleukin-1 | 20/1829 | 69/10880 | 0.0080795796253685 | 0.206638214785039 | 0.190878692485307 | MMP2/RELA/HES1/AKAP12/TNIP2/RPS6KA5/EGR1/ZC3H | 20 | FALSE | FALSE |
| robust_down | BP | GO:0015718 | monocarboxylic acid transport | 25/1829 | 92/10880 | 0.0081674774502272 | 0.206638214785039 | 0.190878692485307 | IRS2/SLC5A6/AKR1C1/SLC27A4/ACACB/ACSL1/ANXA1/S | 25 | FALSE | FALSE |
| robust_down | BP | GO:0045621 | positive regulation of lymphocyte differentiation | 25/1829 | 92/10880 | 0.0081674774502272 | 0.206638214785039 | 0.190878692485307 | BRD2/AXL/MALT1/EP300/ADA/IL15RA/RARA/NFKBIZ/A | 25 | FALSE | FALSE |
| robust_down | BP | GO:0003214 | cardiac left ventricle morphogenesis | 6/1829 | 12/10880 | 0.0082388415580361 | 0.206638214785039 | 0.190878692485307 | TGFBR2/GSK3A/NAGLU/SMAD4/RYR2/RBPJ | 6 | FALSE | FALSE |
| robust_down | BP | GO:0006833 | water transport | 6/1829 | 12/10880 | 0.0082388415580361 | 0.206638214785039 | 0.190878692485307 | HYAL2/AQP3/LARGE1/SLC5A1/INPP5K/HAS2 | 6 | FALSE | FALSE |
| robust_down | BP | GO:0010744 | positive regulation of macrophage derived foam cell diff | 6/1829 | 12/10880 | 0.0082388415580361 | 0.206638214785039 | 0.190878692485307 | APOB/CSF1/AGTR1/PLA2G2A/PLA2G5/CD36 | 6 | FALSE | FALSE |
| robust_down | BP | GO:0036302 | atrioventricular canal development | 6/1829 | 12/10880 | 0.0082388415580361 | 0.206638214785039 | 0.190878692485307 | BMP2/TBX3/ENG/SMAD4/HAS2/RBPJ | 6 | FALSE | FALSE |
| robust_down | BP | GO:0090520 | sphingolipid mediated signaling pathway | 6/1829 | 12/10880 | 0.0082388415580361 | 0.206638214785039 | 0.190878692485307 | RAC1/S1PR2/PLPP3/EZR/SPNS2/PIK3CB | 6 | FALSE | FALSE |
| robust_down | BP | GO:0017158 | regulation of calcium ion-dependent exocytosis | 8/1829 | 19/10880 | 0.0082607165235238 | 0.206638214785039 | 0.190878692485307 | DOC2B/RPH3AL/PPP3CA/SYT7/ATP2A2/RAP1B/STXBP3/ | 8 | FALSE | FALSE |
| robust_down | BP | GO:0044872 | lipoprotein localization | 8/1829 | 19/10880 | 0.0082607165235238 | 0.206638214785039 | 0.190878692485307 | APOB/RXRA/PREB/PPARG/MIA3/SURF4/UNC119B/CD36 | 8 | FALSE | FALSE |
| robust_down | BP | GO:1901679 | nucleotide transmembrane transport | 8/1829 | 19/10880 | 0.0082607165235238 | 0.206638214785039 | 0.190878692485307 | SLC25A36/SLC25A4/LRRC8A/SLC25A33/LRRC8C/SLC25A | 8 | FALSE | FALSE |
| robust_down | BP | GO:0061045 | negative regulation of wound healing | 14/1829 | 43/10880 | 0.0085051807699113 | 0.211725586992045 | 0.195578069878155 | SERPING1/CD109/THBD/PDGFRA/MMRN1/CASK/ANXA2 | 14 | FALSE | FALSE |
| robust_down | BP | GO:0019216 | regulation of lipid metabolic process | 53/1829 | 230/10880 | 0.0085591327903922 | 0.212044284946592 | 0.195872461933976 | SREBF1/IRS1/GPR146/ZFP92/IRS2/APOB/C3/RXRA/A | 53 | FALSE | FALSE |
| robust_down | BP | GO:0009299 | mRNA transcription | 17/1829 | 56/10880 | 0.0086073372833342 | 0.212218224980963 | 0.196033136213736 | SREBF1/RXRA/ATF4/TAF11/EPAS1/RARA/NFKBIZ/THRA | 17 | FALSE | FALSE |
| robust_down | BP | GO:0141091 | transforming growth factor beta receptor superfamily s | 60/1829 | 266/10880 | 0.0086880362267033 | 0.213187860362868 | 0.196928821138609 | SPRY2/VASN/CD109/SKI/ID1/LRRC32/HES1/CREBBP/E | 60 | FALSE | FALSE |
| robust_down | BP | GO:0046718 | symbiont entry into host cell | 27/1829 | 102/10880 | 0.0088998635111801 | 0.217350695133228 | 0.200774172100556 | EGFR/AXL/ILF3/ICAM1/SLC1A5/NPC1/AGTR1/CD55/EPH | 27 | FALSE | FALSE |
| robust_down | BP | GO:0034219 | carbohydrate transmembrane transport | 24/1829 | 88/10880 | 0.0089940909865222 | 0.217589440626992 | 0.200994709370169 | PID1/IRS1/IRS2/C3/SLC27A4/SLC45A4/ACACB/KLF15/S | 24 | FALSE | FALSE |
| robust_down | BP | GO:0099072 | regulation of postsynaptic membrane neurotransmitter | 24/1829 | 88/10880 | 0.0089940909865222 | 0.217589440626992 | 0.200994709370169 | GPSM2/EPS8/AP2A2/LPAR1/ARHGAP44/PORCN/VAC14/ | 24 | FALSE | FALSE |
| robust_down | BP | GO:0016049 | cell growth | 80/1829 | 371/10880 | 0.0091895451479598 | 0.221211018874843 | 0.204340083416312 | RACK1/DCLK1/EGFR/CYFIP1/SSNA1/PTPRS/SH3BP4/AD | 80 | FALSE | FALSE |
| robust_down | BP | GO:0071384 | cellular response to corticosteroid stimulus | 16/1829 | 52/10880 | 0.0092641894736771 | 0.221211018874843 | 0.204340083416312 | ZFP36L2/SERPINF1/ANXA1/PCK2/ETNPPL/ZFP36/ERRF | 16 | FALSE | FALSE |
| robust_down | BP | GO:0045582 | positive regulation of T cell differentiation | 22/1829 | 79/10880 | 0.0093501834987833 | 0.221211018874843 | 0.204340083416312 | BRD2/MALT1/EP300/ADA/RARA/NFKBIZ/ANXA1/ZMIZ1/ | 22 | FALSE | FALSE |
| robust_down | BP | GO:0090130 | tissue migration | 22/1829 | 79/10880 | 0.0093501834987833 | 0.221211018874843 | 0.204340083416312 | SASH1/IRS2/CTSH/PTPN23/SNAI1/TGFBR2/DAAM2/PKN | 22 | FALSE | FALSE |
| robust_down | BP | GO:0043277 | apoptotic cell clearance | 11/1829 | 31/10880 | 0.0094030720018557 | 0.221211018874843 | 0.204340083416312 | AXL/C3/MARCO/RARA/ANXA1/RAC1/C4A/CCL2/FCN3/C | 11 | FALSE | FALSE |
| robust_down | BP | GO:0050670 | regulation of lymphocyte proliferation | 35/1829 | 141/10880 | 0.009443258690843 | 0.221211018874843 | 0.204340083416312 | IRS2/LRRC32/HES1/VCAM1/ADA/TNFRSF1B/PPP3CA/AN | 35 | FALSE | FALSE |
| robust_down | BP | GO:0032388 | positive regulation of intracellular transport | 29/1829 | 112/10880 | 0.0094911638111937 | 0.221211018874843 | 0.204340083416312 | RIPOR1/JUP/EP300/PTPN23/ANXA2/PRKCD/ZC3H12A/ | 29 | FALSE | FALSE |
| robust_down | BP | GO:1903034 | regulation of response to wounding | 29/1829 | 112/10880 | 0.0094911638111937 | 0.221211018874843 | 0.204340083416312 | SERPING1/KLF4/CD109/THBD/PTPRS/PDGFRA/CERS2/ | 29 | FALSE | FALSE |
| robust_down | BP | GO:0043547 | positive regulation of GTPase activity | 20/1829 | 70/10880 | 0.009567771415402 | 0.221211018874843 | 0.204340083416312 | TBC1D2/RACK1/PLXNB1/EPHA2/SYDE2/RALGAPA1/RSU | 20 | FALSE | FALSE |
| robust_down | BP | GO:0002312 | B cell activation involved in immune response | 18/1829 | 61/10880 | 0.0095730753365204 | 0.221211018874843 | 0.204340083416312 | STAT6/PHF14/MSH6/ADA/NFKBIZ/BCL3/RIF1/MAD2L2/E | 18 | FALSE | FALSE |
| robust_down | BP | GO:0046631 | alpha-beta T cell activation | 30/1829 | 117/10880 | 0.0097382405062237 | 0.224023005931121 | 0.206937610757255 | BRD2/STAT6/MALT1/EP300/ADA/ELF4/RARA/NFKBIZ/AN | 30 | FALSE | FALSE |
| robust_down | BP | GO:0050878 | regulation of body fluid levels | 56/1829 | 247/10880 | 0.0098730271253368 | 0.226114261230491 | 0.20886937385157 | SERPING1/PROCR/NEGR1/ZNF385A/AXL/CORO2B/THBD | 56 | FALSE | FALSE |
| robust_down | BP | GO:0022407 | regulation of cell-cell adhesion | 71/1829 | 325/10880 | 0.0100408002439502 | 0.228939131225997 | 0.211478801598243 | BRD2/KLF4/RELA/MALT1/LRRC32/HES1/EP300/VCAM1/ | 71 | FALSE | FALSE |
| robust_down | BP | GO:0051592 | response to calcium ion | 27/1829 | 103/10880 | 0.0101800534256498 | 0.231091697367284 | 0.213467199586313 | JUND/MCOLN1/CPNE8/ENTPD6/KCNIP2/PPP3CA/SLC25A | 27 | FALSE | FALSE |
| robust_down | BP | GO:0008643 | carbohydrate transport | 24/1829 | 89/10880 | 0.0104027020260526 | 0.232246332728493 | 0.214533775235324 | PID1/IRS1/IRS2/C3/SLC27A4/SLC45A4/ACACB/KLF15/S | 24 | FALSE | FALSE |
| robust_down | BP | GO:0002520 | immune system development | 34/1829 | 137/10880 | 0.0104453094993063 | 0.232246332728493 | 0.214533775235324 | LTBR/ASXL1/STAT6/HES1/PBX1/MSH6/ADA/NFKBIZ/BC | 34 | FALSE | FALSE |
| robust_down | BP | GO:0072006 | nephron development | 28/1829 | 108/10880 | 0.0104942652358044 | 0.232246332728493 | 0.214533775235324 | ASXL1/PTCH1/CTNNBIP1/HES1/TEK/PBX1/LAMA5/LGR4 | 28 | FALSE | FALSE |
| robust_down | BP | GO:0010884 | positive regulation of lipid storage | 7/1829 | 16/10880 | 0.0105013381575274 | 0.232246332728493 | 0.214533775235324 | APOB/C3/ACACB/PLIN2/ZC3H12A/HILPDA/CD36 | 7 | FALSE | FALSE |
| robust_down | BP | GO:0060716 | labyrinthine layer blood vessel development | 7/1829 | 16/10880 | 0.0105013381575274 | 0.232246332728493 | 0.214533775235324 | HES1/HS6ST1/GGNBP2/NSDHL/JUNB/PLCD3/RBPJ | 7 | FALSE | FALSE |
| robust_down | BP | GO:1901201 | regulation of extracellular matrix assembly | 7/1829 | 16/10880 | 0.0105013381575274 | 0.232246332728493 | 0.214533775235324 | TGFBR3/SMAD3/PPARG/SMAD4/RGCC/TGFBR1/HAS2 | 7 | FALSE | FALSE |
| robust_down | BP | GO:0042060 | wound healing | 68/1829 | 310/10880 | 0.0105503760138474 | 0.232333707689555 | 0.214614486435529 | GATA2/SERPING1/PROCR/AXL/CD109/THBD/NACA/FUN | 68 | FALSE | FALSE |
| robust_down | BP | GO:0043087 | regulation of GTPase activity | 29/1829 | 113/10880 | 0.0107715807204268 | 0.234064340986746 | 0.2162131308164 | TBC1D2/RACK1/PLXNB1/RIPOR1/SH3BP4/EPHA2/SYDE | 29 | FALSE | FALSE |
| robust_down | BP | GO:0071216 | cellular response to biotic stimulus | 39/1829 | 162/10880 | 0.0108238351236388 | 0.234064340986746 | 0.2162131308164 | RELA/AXL/MALT1/SASH1/TNIP2/TNFRSF1B/PRPF8/RAR | 39 | FALSE | FALSE |
| robust_down | BP | GO:0050863 | regulation of T cell activation | 55/1829 | 243/10880 | 0.0108466124826343 | 0.234064340986746 | 0.2162131308164 | BRD2/MALT1/LRRC32/HES1/EP300/VCAM1/ADA/TNFRS | 55 | FALSE | FALSE |
| robust_down | BP | GO:0043500 | muscle adaptation | 25/1829 | 94/10880 | 0.0108514063383216 | 0.234064340986746 | 0.2162131308164 | GSN/KLF4/ACACB/PDGFRB/TNFRSF1B/PPP3CA/KLF15/G | 25 | FALSE | FALSE |
| robust_down | BP | GO:0002449 | lymphocyte mediated immunity | 41/1829 | 172/10880 | 0.0108560794674621 | 0.234064340986746 | 0.2162131308164 | STAT6/MALT1/ICAM1/C3/CTSH/C1R/MSH6/TNFRSF1B/E | 41 | FALSE | FALSE |
| robust_down | BP | GO:0042306 | regulation of protein import into nucleus | 16/1829 | 53/10880 | 0.0112493341511007 | 0.241532578669258 | 0.223111793996831 | JUP/EP300/APOD/PRKCD/ZC3H12A/SMAD3/HYAL2/PSEN | 16 | FALSE | FALSE |
| robust_down | BP | GO:0034101 | erythrocyte homeostasis | 32/1829 | 128/10880 | 0.0114046522602743 | 0.243851340652255 | 0.225253712692555 | GATA2/AXL/KLF13/TGFBR3/SLC1A5/EPAS1/PTBP3/THR | 32 | FALSE | FALSE |
| robust_down | BP | GO:0007186 | G protein-coupled receptor signaling pathway | 88/1829 | 417/10880 | 0.0116014657227623 | 0.244024025711914 | 0.225413227709822 | NMT2/ADGRA3/PTH1R/GPSM2/GPRC5A/RELA/WASF2/[illegible] | 88 | FALSE | FALSE |
| robust_down | BP | GO:0032720 | negative regulation of tumor necrosis factor production | 12/1829 | 36/10880 | 0.0117676730662155 | 0.244024025711914 | 0.225413227709822 | AXL/ELF4/RARA/BCL3/AKAP8/VSIR/ZC3H12A/ERRFI1/A | 12 | FALSE | FALSE |
| robust_down | BP | GO:0050873 | brown fat cell differentiation | 12/1829 | 36/10880 | 0.0117676730662155 | 0.244024025711914 | 0.225413227709822 | GATA2/EBF2/SIRT1/PRDM16/PEX11A/HNRNPU/CEBPB/[illegible] | 12 | FALSE | FALSE |
| robust_down | BP | GO:0006958 | complement activation, classical pathway | 8/1829 | 20/10880 | 0.0117729263433237 | 0.244024025711914 | 0.225413227709822 | C3/C1R/C1S/CD55/C7/C1RL/C4A/C4B | 8 | FALSE | FALSE |
| robust_down | BP | GO:0010661 | positive regulation of muscle cell apoptotic process | 8/1829 | 20/10880 | 0.0117729263433237 | 0.244024025711914 | 0.225413227709822 | BAG1/ATF4/FOXO1/ATP2A2/MAP3K5/PPARG/SMAD4/B | 8 | FALSE | FALSE |
| robust_down | BP | GO:0044342 | type B pancreatic cell proliferation | 8/1829 | 20/10880 | 0.0117729263433237 | 0.244024025711914 | 0.225413227709822 | NUPR1/IRS2/SGPP2/IGFBP4/RAF1/NR4A1/NR1D1/ERRFI | 8 | FALSE | FALSE |
| robust_down | BP | GO:0042129 | regulation of T cell proliferation | 28/1829 | 109/10880 | 0.0119177632052798 | 0.244024025711914 | 0.225413227709822 | LRRC32/HES1/VCAM1/TNFRSF1B/PPP3CA/ANXA1/CD55/ | 28 | FALSE | FALSE |

| set | ONTOLOGY | ID | Description | GeneRatio | BgRatio | pvalue | p.adjust | qvalue | geneID | Count | contains_NPPA | contains_NPPB |
| --- | --- | --- | --- | --- | --- | --- | --- | --- | --- | --- | --- | --- |
| robust_down | BP | GO:0002262 | myeloid cell homeostasis | 37/1829 | 153/10880 | 0.0119222647652692 | 0.244024025711914 | 0.225413227709822 | GATA2/AXL/CSF1/KLF13/TGFBR3/SLC1A5/EPAS1/PTBP | 37 | FALSE | FALSE |
| robust_down | BP | GO:0060341 | regulation of cellular localization | 89/1829 | 423/10880 | 0.0120868175347796 | 0.244024025711914 | 0.225413227709822 | GSN/PID1/GAS1/RACK1/EGFR/NLGN2/PIM3/RIPOR1/J | 89 | FALSE | FALSE |
| robust_down | BP | GO:0010324 | membrane invagination | 15/1829 | 49/10880 | 0.0121405229070031 | 0.244024025711914 | 0.225413227709822 | GSN/GATA2/C3/GULP1/MARCO/HGS/RAC1/ELMO1/ABC | 15 | FALSE | FALSE |
| robust_down | BP | GO:0010761 | fibroblast migration | 15/1829 | 49/10880 | 0.0121405229070031 | 0.244024025711914 | 0.225413227709822 | AKAP12/TMEM201/MTA2/RAC1/PLEC/HYAL2/FAM114A | 15 | FALSE | FALSE |
| robust_down | BP | GO:0010817 | regulation of hormone levels | 68/1829 | 312/10880 | 0.0121908331048664 | 0.244024025711914 | 0.225413227709822 | SREBF1/IRS1/NLGN2/IRS2/PIM3/ADH1B/AKR1C1/DOC2 | 68 | FALSE | FALSE |
| robust_down | BP | GO:0072538 | T-helper 17 type immune response | 11/1829 | 32/10880 | 0.0121983038089489 | 0.244024025711914 | 0.225413227709822 | BRD2/MALT1/EP300/NFKBIZ/ZC3H12A/JUNB/IL27RA/B | 11 | FALSE | FALSE |
| robust_down | BP | GO:0006346 | DNA methylation-dependent constitutive heterochroma | 9/1829 | 24/10880 | 0.0123390296446044 | 0.244024025711914 | 0.225413227709822 | EHMT1/PPM1D/SIRT1/BAZ2A/MBD2/MBD1/MBD3/CTC[illegible] | 9 | FALSE | FALSE |
| robust_down | BP | GO:0007097 | nuclear migration | 9/1829 | 24/10880 | 0.0123390296446044 | 0.244024025711914 | 0.225413227709822 | SYNE3/TMEM201/CLMN/TACC1/SUN2/NTN1/PCM1/CE[illegible] | 9 | FALSE | FALSE |
| robust_down | BP | GO:0021532 | neural tube patterning | 9/1829 | 24/10880 | 0.0123390296446044 | 0.244024025711914 | 0.225413227709822 | WDR19/PTCH1/HES1/GPR161/SOX17/RNF220/PSEN1/IF | 9 | FALSE | FALSE |
| robust_down | BP | GO:0032094 | response to food | 9/1829 | 24/10880 | 0.0123390296446044 | 0.244024025711914 | 0.225413227709822 | SREBF1/ATN1/TMEM135/BCL10/ETNPPL/PLEC/GPR180/ | 9 | FALSE | FALSE |
| robust_down | BP | GO:2000629 | negative regulation of miRNA metabolic process | 9/1829 | 24/10880 | 0.0123390296446044 | 0.244024025711914 | 0.225413227709822 | RELA/RARA/NFATC4/SMAD3/NCOR2/NFATC3/PPARG/PD | 9 | FALSE | FALSE |
| robust_down | BP | GO:0032801 | receptor catabolic process | 10/1829 | 28/10880 | 0.0124265585773895 | 0.244024025711914 | 0.225413227709822 | ANXA2/PIK3R4/MYLIP/FURIN/ZNRF3/RNF43/KIF16B/ITC | 10 | FALSE | FALSE |
| robust_down | BP | GO:0034121 | regulation of toll-like receptor signaling pathway | 10/1829 | 28/10880 | 0.0124265585773895 | 0.244024025711914 | 0.225413227709822 | BIRC2/BIRC3/LGR4/PDPK1/ARRB2/LRCH4/GDI1/OTUD4 | 10 | FALSE | FALSE |
| robust_down | BP | GO:0046676 | negative regulation of insulin secretion | 10/1829 | 28/10880 | 0.0124265585773895 | 0.244024025711914 | 0.225413227709822 | SREBF1/IRS1/PIM3/JAGN1/FOXO1/KCNJ11/SYTL4/NDUF | 10 | FALSE | FALSE |
| robust_down | BP | GO:0032835 | glomerulus development | 17/1829 | 58/10880 | 0.0124545543881687 | 0.244024025711914 | 0.225413227709822 | ASXL1/HES1/TEK/LGR4/PDGFRB/COL4A4/PDGFRA/GPR4 | 17 | FALSE | FALSE |
| robust_down | BP | GO:0010256 | endomembrane system organization | 101/1829 | 488/10880 | 0.0125600864947351 | 0.245159567073371 | 0.22646216558689 | GSN/SMPD4/ARHGAP21/ZNF385A/TOM1/STX5/ATP6V0 | 101 | FALSE | FALSE |
| robust_down | BP | GO:0015849 | organic acid transport | 46/1829 | 199/10880 | 0.0128654023609453 | 0.248132863079631 | 0.229208699448679 | IRS2/SLC5A6/AKR1C1/SLC27A4/ACACB/ACSL1/SLC1A5/ | 46 | FALSE | FALSE |
| robust_down | BP | GO:0046942 | carboxylic acid transport | 46/1829 | 199/10880 | 0.0128654023609453 | 0.248132863079631 | 0.229208699448679 | IRS2/SLC5A6/AKR1C1/SLC27A4/ACACB/ACSL1/SLC1A5/ | 46 | FALSE | FALSE |
| robust_down | BP | GO:0042789 | mRNA transcription by RNA polymerase II | 14/1829 | 45/10880 | 0.013049379416845 | 0.248132863079631 | 0.229208699448679 | SREBF1/RXRA/ATF4/TAF11/EPAS1/RARA/NFKBIZ/THRA | 14 | FALSE | FALSE |
| robust_down | BP | GO:1903039 | positive regulation of leukocyte cell-cell adhesion | 43/1829 | 184/10880 | 0.0130993608900011 | 0.248132863079631 | 0.229208699448679 | BRD2/RELA/MALT1/HES1/EP300/VCAM1/ADA/PPP3CA/[illegible] | 43 | FALSE | FALSE |
| robust_down | BP | GO:0014745 | negative regulation of muscle adaptation | 6/1829 | 13/10880 | 0.0131507383458253 | 0.248132863079631 | 0.229208699448679 | KLF4/FOXO1/SMAD3/MLIP/ERRFI1/PPARG | 6 | FALSE | FALSE |
| robust_down | BP | GO:0031340 | positive regulation of vesicle fusion | 6/1829 | 13/10880 | 0.0131507383458253 | 0.248132863079631 | 0.229208699448679 | DOC2B/RPH3AL/ANXA1/SYT7/ANXA2/ANXA2P2 | 6 | FALSE | FALSE |
| robust_down | BP | GO:0050872 | white fat cell differentiation | 6/1829 | 13/10880 | 0.0131507383458253 | 0.248132863079631 | 0.229208699448679 | PDGFRA/CTBP2/SIRT1/NPR2/PPARG/FABP4 | 6 | FALSE | FALSE |
| robust_down | BP | GO:0044409 | symbiont entry into host | 27/1829 | 105/10880 | 0.0131897022011373 | 0.248132863079631 | 0.229208699448679 | EGFR/AXL/ILF3/ICAM1/SLC1A5/NPC1/AGTR1/CD55/EPH | 27 | FALSE | FALSE |
| robust_down | BP | GO:0006909 | phagocytosis | 41/1829 | 174/10880 | 0.0131994022412229 | 0.248132863079631 | 0.229208699448679 | GSN/GATA2/CD302/RACK1/AXL/MYO7A/C3/C1R/ANXA3 | 41 | FALSE | FALSE |
| robust_down | BP | GO:0034109 | homotypic cell-cell adhesion | 20/1829 | 72/10880 | 0.0132021534058604 | 0.248132863079631 | 0.229208699448679 | JUP/PDGFRA/MMRN1/PLPP3/PRKCD/TMX1/DSG2/PTPR | 20 | FALSE | FALSE |
| robust_down | BP | GO:0070663 | regulation of leukocyte proliferation | 38/1829 | 159/10880 | 0.0132420992328543 | 0.248132863079631 | 0.229208699448679 | STAT6/IRS2/LRRC32/HES1/VCAM1/ADA/CSF1/TNFRSF1B | 38 | FALSE | FALSE |
| robust_down | BP | GO:0030509 | BMP signaling pathway | 28/1829 | 110/10880 | 0.0134935806891007 | 0.251929062648319 | 0.232715377101882 | SKI/ID1/HES1/RGMB/TGFBR3/RGMA/BMP2/NEO1/ACVR | 28 | FALSE | FALSE |
| robust_down | BP | GO:1902807 | negative regulation of cell cycle G1/S phase transition | 16/1829 | 54/10880 | 0.0135544558217819 | 0.25215202472795 | 0.232921334699213 | CTDSP2/KLF4/JADE1/CDK2/PKD2/RFWD3/FAM107A/AP | 16 | FALSE | FALSE |
| robust_down | BP | GO:0023061 | signal release | 65/1829 | 298/10880 | 0.0137835497073219 | 0.255362755357517 | 0.235887194935335 | CADPS2/SREBF1/IRS1/NLGN2/IRS2/PIM3/DOC2B/JAGN | 65 | FALSE | FALSE |
| robust_down | BP | GO:0032365 | intracellular lipid transport | 13/1829 | 41/10880 | 0.0139527711459661 | 0.255362755357517 | 0.235887194935335 | NPC1/SERAC1/SYT7/ANXA2/SLC25A20/LDLR/CPT1A/VP | 13 | FALSE | FALSE |
| robust_down | BP | GO:1904888 | cranial skeletal system development | 13/1829 | 41/10880 | 0.0139527711459661 | 0.255362755357517 | 0.235887194935335 | WDR19/PDGFRA/TGFBR2/FOXN3/SMAD3/MMP14/SLC3 | 13 | FALSE | FALSE |
| robust_down | BP | GO:1904659 | D-glucose transmembrane transport | 21/1829 | 77/10880 | 0.0139552496967383 | 0.255362755357517 | 0.235887194935335 | PID1/IRS1/IRS2/C3/SLC27A4/ACACB/KLF15/SLC2A8/YE | 21 | FALSE | FALSE |
| robust_down | BP | GO:0030218 | erythrocyte differentiation | 30/1829 | 120/10880 | 0.0139748296159169 | 0.255362755357517 | 0.235887194935335 | GATA2/KLF13/TGFBR3/SLC1A5/EPAS1/PTBP3/THRA/RA | 30 | FALSE | FALSE |
| robust_down | BP | GO:0001822 | kidney development | 52/1829 | 231/10880 | 0.0143779203789672 | 0.258662822658614 | 0.238935578469824 | TNS2/ASXL1/GFRA1/PTCH1/CTNNBIP1/HES1/CTSH/TEK | 52 | FALSE | FALSE |
| robust_down | BP | GO:1903131 | mononuclear cell differentiation | 74/1829 | 346/10880 | 0.0143788745002952 | 0.258662822658614 | 0.238935578469824 | GATA2/LTBR/BRD2/ZFP36L2/STAT6/AXL/MALT1/PHF14/ | 74 | FALSE | FALSE |
| robust_down | BP | GO:0007178 | cell surface receptor protein serine/threonine kinase si | 62/1829 | 283/10880 | 0.0144940235650466 | 0.258662822658614 | 0.238935578469824 | SPRY2/VASN/CD109/SKI/ID1/LRRC32/HES1/CREBBP/ | 62 | FALSE | FALSE |
| robust_down | BP | GO:0015711 | organic anion transport | 57/1829 | 257/10880 | 0.0145400849764061 | 0.258662822658614 | 0.238935578469824 | IRS2/CALHM2/SLC5A6/AKR1C1/SLC27A4/ACACB/ACSL1/ | 57 | FALSE | FALSE |
| robust_down | BP | GO:0071356 | cellular response to tumor necrosis factor | 39/1829 | 165/10880 | 0.0146100846361345 | 0.258662822658614 | 0.238935578469824 | PID1/SMPD4/RELA/ZFP36L2/HES1/BIRC2/AKAP12/VCAM | 39 | FALSE | FALSE |
| robust_down | BP | GO:1903078 | positive regulation of protein localization to plasma m | 15/1829 | 50/10880 | 0.0147167981734585 | 0.258662822658614 | 0.238935578469824 | RACK1/EGFR/CNST/WNK3/EPHA2/EZR/PDPK1/RAB11A/S | 15 | FALSE | FALSE |
| robust_down | BP | GO:0010883 | regulation of lipid storage | 12/1829 | 37/10880 | 0.014815182442959 | 0.258662822658614 | 0.238935578469824 | APOB/C3/ACACB/PLIN2/SIRT1/ZC3H12A/ABCA1/PPARG/ | 12 | FALSE | FALSE |
| robust_down | BP | GO:0046627 | negative regulation of insulin receptor signaling pathway | 12/1829 | 37/10880 | 0.014815182442959 | 0.258662822658614 | 0.238935578469824 | PID1/TNS2/IRS1/RELA/SLC27A4/PIP4K2C/ZNF592/PRKC | 12 | FALSE | FALSE |
| robust_down | BP | GO:0048704 | embryonic skeletal system morphogenesis | 12/1829 | 37/10880 | 0.014815182442959 | 0.258662822658614 | 0.238935578469824 | WDR19/PDGFRA/TGFBR2/SMAD3/MMP14/OSR1/SLC39 | 12 | FALSE | FALSE |
| robust_down | BP | GO:0071322 | cellular response to carbohydrate stimulus | 27/1829 | 106/10880 | 0.0149424010085268 | 0.258662822658614 | 0.238935578469824 | RACK1/IRS2/PIM3/ICAM1/JAGN1/UNC13B/SERPINF1/S | 27 | FALSE | FALSE |
| robust_down | BP | GO:0070661 | leukocyte proliferation | 47/1829 | 206/10880 | 0.0152039651827736 | 0.258662822658614 | 0.238935578469824 | STAT6/MALT1/IRS2/LRRC32/HES1/VCAM1/ADA/CSF1/T | 47 | FALSE | FALSE |
| robust_down | BP | GO:1903305 | regulation of regulated secretory pathway | 20/1829 | 73/10880 | 0.0153892571108964 | 0.258662822658614 | 0.238935578469824 | GATA2/DOC2B/RPH3AL/DVL1/PPP3CA/SYN1/CASK/SYT7 | 20 | FALSE | FALSE |
| robust_down | BP | GO:0017156 | calcium-ion regulated exocytosis | 11/1829 | 33/10880 | 0.0155827156107794 | 0.258662822658614 | 0.238935578469824 | CADPS2/DOC2B/RPH3AL/UNC13B/SYN2/PPP3CA/SYT7/A | 11 | FALSE | FALSE |
| robust_down | BP | GO:0050994 | regulation of lipid catabolic process | 11/1829 | 33/10880 | 0.0155827156107794 | 0.258662822658614 | 0.238935578469824 | IRS1/IRS2/ACACB/THRA/FUT1/PRKCD/LONP2/LDLR/CPT | 11 | FALSE | FALSE |
| robust_down | BP | GO:0048545 | response to steroid hormone | 57/1829 | 258/10880 | 0.0156952485953479 | 0.258662822658614 | 0.238935578469824 | SREBF1/RELA/JUND/ZFP36L2/KDM1A/RXRA/EP300/SER | 57 | FALSE | FALSE |
| robust_down | BP | GO:0072132 | mesenchyme morphogenesis | 14/1829 | 46/10880 | 0.0159307270486229 | 0.258662822658614 | 0.238935578469824 | ADAMTS5/SNAI1/BMP2/TBX3/TGFBR2/ACVRL1/SMAD3/ | 14 | FALSE | FALSE |
| robust_down | BP | GO:0044788 | host-mediated perturbation of viral process | 18/1829 | 64/10880 | 0.0159634177037637 | 0.258662822658614 | 0.238935578469824 | SP1/EP300/TAF11/IGF2R/YTHDC2/FASN/ZC3H12A/PSM | 18 | FALSE | FALSE |
| robust_down | BP | GO:0002430 | complement receptor mediated signaling pathway | 5/1829 | 10/10880 | 0.015986087096221 | 0.258662822658614 | 0.238935578469824 | C3/C3AR1/CMKLR1/RGCC/FPR3 | 5 | FALSE | FALSE |
| robust_down | BP | GO:0003376 | sphingosine-1-phosphate receptor signaling pathway | 5/1829 | 10/10880 | 0.015986087096221 | 0.258662822658614 | 0.238935578469824 | RAC1/S1PR2/EZR/SPNS2/PIK3CB | 5 | FALSE | FALSE |
| robust_down | BP | GO:0009188 | ribonucleoside diphosphate biosynthetic process | 5/1829 | 10/10880 | 0.015986087096221 | 0.258662822658614 | 0.238935578469824 | CMPK1/AK3/AK9/AK2/AK1 | 5 | FALSE | FALSE |
| robust_down | BP | GO:0010226 | response to lithium ion | 5/1829 | 10/10880 | 0.015986087096221 | 0.258662822658614 | 0.238935578469824 | IMPA2/NFATC4/GSK3A/LIG4/FABP4 | 5 | FALSE | FALSE |
| robust_down | BP | GO:0032060 | bleb assembly | 5/1829 | 10/10880 | 0.015986087096221 | 0.258662822658614 | 0.238935578469824 | PMP22/EMP3/LPAR1/EMP1/EMP2 | 5 | FALSE | FALSE |
| robust_down | BP | GO:0044650 | adhesion of symbiont to host cell | 5/1829 | 10/10880 | 0.015986087096221 | 0.258662822658614 | 0.238935578469824 | ICAM1/DPP4/ZDHHC20/NECTIN2/ZDHHC9 | 5 | FALSE | FALSE |
| robust_down | BP | GO:0044849 | estrous cycle | 5/1829 | 10/10880 | 0.015986087096221 | 0.258662822658614 | 0.238935578469824 | NCOA1/EGR1/NCOR2/ADNP/HAS2 | 5 | FALSE | FALSE |
| robust_down | BP | GO:0050667 | homocysteine metabolic process | 5/1829 | 10/10880 | 0.015986087096221 | 0.258662822658614 | 0.238935578469824 | MPST/MTHFR/MTHFD1/NOX4/CTH | 5 | FALSE | FALSE |
| robust_down | BP | GO:0070778 | L-aspartate transmembrane transport | 5/1829 | 10/10880 | 0.015986087096221 | 0.258662822658614 | 0.238935578469824 | SLC1A5/SLC25A13/SLC1A1/SLC25A12/SLC25A18 | 5 | FALSE | FALSE |
| robust_down | BP | GO:2000318 | positive regulation of T-helper 17 type immune response | 5/1829 | 10/10880 | 0.015986087096221 | 0.258662822658614 | 0.238935578469824 | BRD2/MALT1/EP300/NFKBIZ/BRD4 | 5 | FALSE | FALSE |
| robust_down | BP | GO:0007548 | sex differentiation | 40/1829 | 171/10880 | 0.0160223230890983 | 0.258662822658614 | 0.238935578469824 | GFRA1/MMP2/NUPR1/AXL/WDR19/ADAM15/HSD17B4/ | 40 | FALSE | FALSE |

| set | ONTOLOGY | ID | Description | GeneRatio | BgRatio | pvalue | p.adjust | qvalue | geneID | Count | contains_NPPA | contains_NPPB |
|---|---|---|---|---|---|---|---|---|---|---|---|---|
| robust_down | BP | GO:0030301 | cholesterol transport | 21/1829 | 78/10880 | 0.0161558910131269 | 0.258662822658614 | 0.238935578469824 | PTCH1/PLTP/APOB/RXRA/TSKU/SOAT1/NPC1/SERAC1/S[illegible] | 21 | FALSE | FALSE |
| robust_down | BP | GO:0010614 | negative regulation of cardiac muscle hypertrophy | 10/1829 | 29/10880 | 0.016173896982948 | 0.258662822658614 | 0.238935578469824 | TNFRSF1B/FOXO1/SMAD3/MLIP/ERRFI1/PPARG/GSK3A | 10 | FALSE | FALSE |
| robust_down | BP | GO:0019432 | triglyceride biosynthetic process | 10/1829 | 29/10880 | 0.016173896982948 | 0.258662822658614 | 0.238935578469824 | SREBF1/C3/LPIN2/ACSL1/SIRT1/PCK2/GPAT4/LDLR/TMX | 10 | FALSE | FALSE |
| robust_down | BP | GO:0032366 | intracellular sterol transport | 10/1829 | 29/10880 | 0.016173896982948 | 0.258662822658614 | 0.238935578469824 | NPC1/SERAC1/SYT7/ANXA2/LDLR/VPS53/ABCA1/VPS54 | 10 | FALSE | FALSE |
| robust_down | BP | GO:0051938 | L-glutamate import | 10/1829 | 29/10880 | 0.016173896982948 | 0.258662822658614 | 0.238935578469824 | SLC25A13/SLC1A1/CLN8/PSEN1/EPM2A/KCNJ8/VPS54/S | 10 | FALSE | FALSE |
| robust_down | BP | GO:0060323 | head morphogenesis | 10/1829 | 29/10880 | 0.016173896982948 | 0.258662822658614 | 0.238935578469824 | MMP2/SKI/EP300/PDGFRA/ANKRD11/MSX1/CRISPLD2/[illegible] | 10 | FALSE | FALSE |
| robust_down | BP | GO:0090278 | negative regulation of peptide hormone secretion | 10/1829 | 29/10880 | 0.016173896982948 | 0.258662822658614 | 0.238935578469824 | SREBF1/IRS1/PIM3/JAGN1/FOXO1/KCNJ11/SYTL4/NDUF | 10 | FALSE | FALSE |
| robust_down | BP | GO:2000300 | regulation of synaptic vesicle exocytosis | 10/1829 | 29/10880 | 0.016173896982948 | 0.258662822658614 | 0.238935578469824 | DVL1/PPP3CA/SYN1/CASK/ATP2A2/STXBP5/FMR1/RAP1 | 10 | FALSE | FALSE |
| robust_down | BP | GO:0007586 | digestion | 16/1829 | 55/10880 | 0.0162116565004991 | 0.258662822658614 | 0.238935578469824 | NEGR1/AKR1C1/WNK3/PPP3CA/NPC1/NPR2/LDLR/PIR/[illegible] | 16 | FALSE | FALSE |
| robust_down | BP | GO:1903053 | regulation of extracellular matrix organization | 16/1829 | 55/10880 | 0.0162116565004991 | 0.258662822658614 | 0.238935578469824 | TIMP3/TNFRSF1B/TGFBR3/CST3/BMP2/SMAD3/DPP4/P | 16 | FALSE | FALSE |
| robust_down | BP | GO:0010878 | cholesterol storage | 8/1829 | 21/10880 | 0.0162702863888219 | 0.258662822658614 | 0.238935578469824 | APOB/SOAT1/NPC1/ABCA1/PPARG/NPC2/CD36/ABCG1 | 8 | FALSE | FALSE |
| robust_down | BP | GO:0015813 | L-glutamate transmembrane transport | 8/1829 | 21/10880 | 0.0162702863888219 | 0.258662822658614 | 0.238935578469824 | SLC25A13/SLC1A1/CLN8/PSEN1/EPM2A/SLC25A12/TTYH | 8 | FALSE | FALSE |
| robust_down | BP | GO:0031338 | regulation of vesicle fusion | 8/1829 | 21/10880 | 0.0162702863888219 | 0.258662822658614 | 0.238935578469824 | DOC2B/RPH3AL/ANKRD27/ANXA1/SYT7/ANXA2/ANXA2[illegible] | 8 | FALSE | FALSE |
| robust_down | BP | GO:0007264 | small GTPase-mediated signal transduction | 86/1829 | 412/10880 | 0.0163760925868728 | 0.258662822658614 | 0.238935578469824 | RGL3/ARHGAP21/WASF2/SPRY2/EPS8/CDC42EP2/CYFI | 86 | FALSE | FALSE |
| robust_down | BP | GO:0007159 | leukocyte cell-cell adhesion | 59/1829 | 269/10880 | 0.0163869856318882 | 0.258662822658614 | 0.238935578469824 | BRD2/KLF4/RELA/MALT1/LRRC32/ICAM1/HES1/EP300/ | 59 | FALSE | FALSE |
| robust_down | BP | GO:0050727 | regulation of inflammatory response | 54/1829 | 243/10880 | 0.0164135263313753 | 0.258662822658614 | 0.238935578469824 | KLF4/RELA/NUPR1/CALHM2/C3/BIRC2/TEK/BIRC3/RIP | 54 | FALSE | FALSE |
| robust_down | BP | GO:0042176 | regulation of protein catabolic process | 67/1829 | 311/10880 | 0.0164142718822757 | 0.258662822658614 | 0.238935578469824 | TIMP3/RELA/NUPR1/RACK1/EGFR/STX5/KEAP1/TNFRSF | 67 | FALSE | FALSE |
| robust_down | BP | GO:0072001 | renal system development | 53/1829 | 238/10880 | 0.0166502621785372 | 0.261581710384154 | 0.241631853566577 | TNS2/ASXL1/GFRA1/PTCH1/CTNNBIP1/HES1/CTSH/TEK | 53 | FALSE | FALSE |
| robust_down | BP | GO:0003014 | renal system process | 22/1829 | 83/10880 | 0.0168275897652785 | 0.262765363819636 | 0.242725234190078 | GSN/CORO2B/WNK3/PPP3CA/EMP2/AGTR1/TBC1D8B/[illegible] | 22 | FALSE | FALSE |
| robust_down | BP | GO:1990830 | cellular response to leukemia inhibitory factor | 22/1829 | 83/10880 | 0.0168275897652785 | 0.262765363819636 | 0.242725234190078 | KLF4/SPRY2/EPS8/ICAM1/SOX17/GFPT2/RNF125/RIF1 | 22 | FALSE | FALSE |
| robust_down | BP | GO:0048608 | reproductive structure development | 44/1829 | 192/10880 | 0.017060143934467 | 0.265591908442019 | 0.245336208846111 | GFRA1/MMP2/NUPR1/AXL/WDR19/PTCH1/C3/ADAM15 | 44 | FALSE | FALSE |
| robust_down | BP | GO:0040017 | positive regulation of locomotion | 92/1829 | 445/10880 | 0.0171145968123859 | 0.265637100524773 | 0.245377954298063 | GATA2/MMP2/RACK1/SPRY2/EGFR/SASH1/IRS2/SP1/RI | 92 | FALSE | FALSE |
| robust_down | BP | GO:0046635 | positive regulation of alpha-beta T cell activation | 13/1829 | 42/10880 | 0.017177292418259 | 0.265809573066933 | 0.245537273005744 | BRD2/MALT1/EP300/ADA/RARA/NFKBIZ/ANXA1/CD55/ | 13 | FALSE | FALSE |
| robust_down | BP | GO:0016042 | lipid catabolic process | 50/1829 | 223/10880 | 0.0173454384635448 | 0.266234850656682 | 0.24593011626738 | SMPD4/IRS1/IRS2/APOB/LPIN2/HSD17B4/SLC27A4/AC | 50 | FALSE | FALSE |
| robust_down | BP | GO:0071772 | response to BMP | 29/1829 | 117/10880 | 0.0173681664307139 | 0.266234850656682 | 0.24593011626738 | SKI/ID1/HES1/RGMB/TGFBR3/RGMA/BMP2/NEO1/ACVR | 29 | FALSE | FALSE |
| robust_down | BP | GO:0071773 | cellular response to BMP stimulus | 29/1829 | 117/10880 | 0.0173681664307139 | 0.266234850656682 | 0.24593011626738 | SKI/ID1/HES1/RGMB/TGFBR3/RGMA/BMP2/NEO1/ACVR | 29 | FALSE | FALSE |
| robust_down | BP | GO:0070555 | response to interleukin-1 | 23/1829 | 88/10880 | 0.017411438903804 | 0.266234850656682 | 0.24593011626738 | MMP2/RELA/HES1/AKAP12/TNIP2/RPS6KA5/YTHDC2/E[illegible] | 23 | FALSE | FALSE |
| robust_down | BP | GO:0010810 | regulation of cell-substrate adhesion | 41/1829 | 177/10880 | 0.0174750690822431 | 0.266417251422482 | 0.246098606010288 | LIMS2/CORO2B/VIT/JUP/ADAM15/FBLN2/TEK/CSF1/A | 41 | FALSE | FALSE |
| robust_down | BP | GO:0022600 | digestive system process | 15/1829 | 51/10880 | 0.0176956247101315 | 0.268983935490583 | 0.248469538702732 | NEGR1/AKR1C1/WNK3/PPP3CA/NPC1/NPR2/LDLR/EZR/[illegible] | 15 | FALSE | FALSE |
| robust_down | BP | GO:0002285 | lymphocyte activation involved in immune response | 34/1829 | 142/10880 | 0.0178806935164895 | 0.270997687324912 | 0.250329709230852 | BRD2/STAT6/MALT1/PHF14/ICAM1/EP300/MSH6/ADA/[illegible] | 34 | FALSE | FALSE |
| robust_down | BP | GO:0031589 | cell-substrate adhesion | 62/1829 | 286/10880 | 0.017979350914967 | 0.271693827756084 | 0.250972757640008 | AXL/FBLN5/LIMS2/CORO2B/VIT/JUP/ADAM15/SNED1/F | 62 | FALSE | FALSE |
| robust_down | BP | GO:1900077 | negative regulation of cellular response to insulin stimul | 12/1829 | 38/10880 | 0.0184252829916152 | 0.276004311790096 | 0.254954497209559 | PID1/TNS2/IRS1/RELA/SLC27A4/PIP4K2C/ZNF592/PRKC | 12 | FALSE | FALSE |
| robust_down | BP | GO:1903556 | negative regulation of tumor necrosis factor superfamily | 12/1829 | 38/10880 | 0.0184252829916152 | 0.276004311790096 | 0.254954497209559 | AXL/ELF4/RARA/BCL3/AKAP8/VSIR/ZC3H12A/ERRFI1/A | 12 | FALSE | FALSE |
| robust_down | BP | GO:1990776 | response to angiotensin | 12/1829 | 38/10880 | 0.0184252829916152 | 0.276004311790096 | 0.254954497209559 | RELA/PPP3CA/RAC1/AGTR1/PRKCD/SMAD3/FAM114A1 | 12 | FALSE | FALSE |
| robust_down | BP | GO:0008645 | hexose transmembrane transport | 21/1829 | 79/10880 | 0.0186200264924582 | 0.277788182560949 | 0.256602318841474 | PID1/IRS1/IRS2/C3/SLC27A4/ACACB/KLF15/SLC2A8/YE | 21 | FALSE | FALSE |
| robust_down | BP | GO:0016079 | synaptic vesicle exocytosis | 18/1829 | 65/10880 | 0.0187060934113427 | 0.277788182560949 | 0.256602318841474 | CADPS2/DOC2B/RPH3AL/UNC13B/NAPA/DVL1/PPP3CA/ | 18 | FALSE | FALSE |
| robust_down | BP | GO:0035924 | cellular response to vascular endothelial growth factor s | 18/1829 | 65/10880 | 0.0187060934113427 | 0.277788182560949 | 0.256602318841474 | DCN/GAS1/RELA/SPRY2/VCAM1/PDGFRB/PDGFRA/ANXA | 18 | FALSE | FALSE |
| robust_down | BP | GO:0060562 | epithelial tube morphogenesis | 55/1829 | 250/10880 | 0.018833107405537 | 0.278870696726242 | 0.25760227370792 | BRD2/SPRY2/SOX18/PTCH1/SKI/CTNNBIP1/HES1/CTS | 55 | FALSE | FALSE |
| robust_down | BP | GO:0042093 | T-helper cell differentiation | 16/1829 | 56/10880 | 0.019253384187365 | 0.281051567433683 | 0.25961681757895 | BRD2/STAT6/MALT1/EP300/RARA/NFKBIZ/ANXA1/BCL3/ | 16 | FALSE | FALSE |
| robust_down | BP | GO:0050871 | positive regulation of B cell activation | 16/1829 | 56/10880 | 0.019253384187365 | 0.281051567433683 | 0.25961681757895 | STAT6/IRS2/TNIP2/ADA/CD320/RIF1/MMP14/MAD2L2/[illegible] | 16 | FALSE | FALSE |
| robust_down | BP | GO:0016445 | somatic diversification of immunoglobulins | 14/1829 | 47/10880 | 0.0192742869341298 | 0.281051567433683 | 0.25961681757895 | STAT6/MSH6/NFKBIZ/RIF1/CTNNBL1/MAD2L2/EXOSC6/ | 14 | FALSE | FALSE |
| robust_down | BP | GO:0050818 | regulation of coagulation | 14/1829 | 47/10880 | 0.0192742869341298 | 0.281051567433683 | 0.25961681757895 | SERPING1/PROCR/THBD/PDGFRA/ANXA2/TFPI/PRKCD/ | 14 | FALSE | FALSE |
| robust_down | BP | GO:1903530 | regulation of secretion by cell | 72/1829 | 340/10880 | 0.0193894372335805 | 0.281051567433683 | 0.25961681757895 | CADPS2/GATA2/SREBF1/IRS1/NLGN2/IRS2/PIM3/DOC2 | 72 | FALSE | FALSE |
| robust_down | BP | GO:0050870 | positive regulation of T cell activation | 39/1829 | 168/10880 | 0.0194073576527717 | 0.281051567433683 | 0.25961681757895 | BRD2/MALT1/HES1/EP300/VCAM1/ADA/PPP3CA/RARA/ | 39 | FALSE | FALSE |
| robust_down | BP | GO:0007584 | response to nutrient | 30/1829 | 123/10880 | 0.0195839624835633 | 0.281051567433683 | 0.25961681757895 | SREBF1/RELA/RXRA/VCAM1/SLC27A4/ACACB/ACSL1/R | 30 | FALSE | FALSE |
| robust_down | BP | GO:0071248 | cellular response to metal ion | 30/1829 | 123/10880 | 0.0195839624835633 | 0.281051567433683 | 0.25961681757895 | JUND/MCOLN1/CPNE8/ATF4/SERPINF1/CACNA1H/HVCN | 30 | FALSE | FALSE |
| robust_down | BP | GO:1904375 | regulation of protein localization to cell periphery | 30/1829 | 123/10880 | 0.0195839624835633 | 0.281051567433683 | 0.25961681757895 | PID1/GPSM2/RACK1/EGFR/CNST/STX8/WNK3/PPP2R5A | 30 | FALSE | FALSE |
| robust_down | BP | GO:0120162 | positive regulation of cold-induced thermogenesis | 19/1829 | 70/10880 | 0.0197255549832321 | 0.281051567433683 | 0.25961681757895 | STAT6/KDM1A/EBF2/ACSL1/EPAS1/EHMT1/PRKAB1/TH | 19 | FALSE | FALSE |
| robust_down | BP | GO:0031998 | regulation of fatty acid beta-oxidation | 6/1829 | 14/10880 | 0.0197935736399951 | 0.281051567433683 | 0.25961681757895 | IRS1/IRS2/ACACB/LONP2/CPT1A/MLYCD | 6 | FALSE | FALSE |
| robust_down | BP | GO:0061323 | cell proliferation involved in heart morphogenesis | 6/1829 | 14/10880 | 0.0197935736399951 | 0.281051567433683 | 0.25961681757895 | HES1/NACA/TBX3/SMAD4/PIM1/RBPJ | 6 | FALSE | FALSE |
| robust_down | BP | GO:1905244 | regulation of modification of synaptic structure | 6/1829 | 14/10880 | 0.0197935736399951 | 0.281051567433683 | 0.25961681757895 | CYFIP1/BAIAP2/AGAP1/RHOB/STRN4/RHOA | 6 | FALSE | FALSE |
| robust_down | BP | GO:2000136 | regulation of cell proliferation involved in heart morpho | 6/1829 | 14/10880 | 0.0197935736399951 | 0.281051567433683 | 0.25961681757895 | HES1/NACA/TBX3/SMAD4/PIM1/RBPJ | 6 | FALSE | FALSE |
| robust_down | BP | GO:0008202 | steroid metabolic process | 46/1829 | 204/10880 | 0.0197985094078065 | 0.281051567433683 | 0.25961681757895 | SREBF1/GPR146/LSS/APOB/AKR1C1/HSD17B4/PBX1/SN | 46 | FALSE | FALSE |
| robust_down | BP | GO:0090150 | establishment of protein localization to membrane | 51/1829 | 230/10880 | 0.0200358949842352 | 0.283640018829023 | 0.262007857486153 | RACK1/SYNE3/EGFR/SEC63/CNST/LPAR1/MTCH1/NACA | 51 | FALSE | FALSE |
| robust_down | BP | GO:0051046 | regulation of secretion | 78/1829 | 373/10880 | 0.0206049537685992 | 0.289064812506305 | 0.26701892247817 | CADPS2/GATA2/SREBF1/IRS1/NEGR1/NLGN2/IRS2/PIM | 78 | FALSE | FALSE |
| robust_down | BP | GO:0002792 | negative regulation of peptide secretion | 10/1829 | 30/10880 | 0.0206966730123053 | 0.289064812506305 | 0.26701892247817 | SREBF1/IRS1/PIM3/JAGN1/FOXO1/KCNJ11/SYTL4/NDUF | 10 | FALSE | FALSE |
| robust_down | BP | GO:0014741 | negative regulation of muscle hypertrophy | 10/1829 | 30/10880 | 0.0206966730123053 | 0.289064812506305 | 0.26701892247817 | TNFRSF1B/FOXO1/SMAD3/MLIP/ERRFI1/PPARG/GSK3A | 10 | FALSE | FALSE |
| robust_down | BP | GO:0070293 | renal absorption | 10/1829 | 30/10880 | 0.0206966730123053 | 0.289064812506305 | 0.26701892247817 | GSN/WNK3/PPP3CA/HYAL2/CD2AP/AQP3/SGK1/SLC5A1 | 10 | FALSE | FALSE |
| robust_down | BP | GO:0002366 | leukocyte activation involved in immune response | 42/1829 | 184/10880 | 0.0206995761332867 | 0.289064812506305 | 0.26701892247817 | GATA2/BRD2/STAT6/MALT1/PHF14/ICAM1/ANXA3/EP30 | 42 | FALSE | FALSE |
| robust_down | BP | GO:0007179 | transforming growth factor beta receptor signaling pat | 41/1829 | 179/10880 | 0.020899946129299 | 0.291074114606156 | 0.268874982636387 | SPRY2/VASN/CD109/SKI/ID1/LRRC32/CREBBP/EP300/ | 41 | FALSE | FALSE |
| robust_down | BP | GO:0003229 | ventricular cardiac muscle tissue development | 15/1829 | 52/10880 | 0.0211137741303158 | 0.292471177670745 | 0.270165496936299 | TGFBR3/KCNJ11/TBX3/MYH6/ENG/DSG2/NAGLU/SMAD | 15 | FALSE | FALSE |
| robust_down | BP | GO:0046824 | positive regulation of nucleocytoplasmic transport | 15/1829 | 52/10880 | 0.0211137741303158 | 0.292471177670745 | 0.270165496936299 | JUP/EP300/PRKCD/ZC3H12A/SMAD3/HYAL2/PSEN1/DH | 15 | FALSE | FALSE |

| set | ONTOLOGY | ID | Description | GeneRatio | BgRatio | pvalue | p.adjust | qvalue | geneID | Count | contains_NPPA | contains_NPPB |
|---|---|---|---|---|---|---|---|---|---|---|---|---|
| robust_down | BP | GO:0030512 | negative regulation of transforming growth factor beta | 21/1829 | 80/10880 | 0.0213671633063511 | 0.294478905855617 | 0.272020103216133 | SPRY2/VASN/CD109/SKI/LRRC32/ING1/TGFBR3/BMP2/ | 21 | FALSE | FALSE |
| robust_down | BP | GO:0035303 | regulation of dephosphorylation | 7/1829 | 18/10880 | 0.0214837025491222 | 0.294478905855617 | 0.272020103216133 | BMP2/URI1/EPM2A/INPP5K/IQGAP1/SMG7/MTMR3 | 7 | FALSE | FALSE |
| robust_down | BP | GO:0002335 | mature B cell differentiation | 9/1829 | 26/10880 | 0.0215162693542759 | 0.294478905855617 | 0.272020103216133 | MALT1/PHF14/ADA/NFKBIZ/BCL3/XBP1/DOCK11/PLCL2/ | 9 | FALSE | FALSE |
| robust_down | BP | GO:0002455 | humoral immune response mediated by circulating imm | 9/1829 | 26/10880 | 0.0215162693542759 | 0.294478905855617 | 0.272020103216133 | C3/C1R/C1S/BCL3/CD55/C7/C1RL/C4A/C4B | 9 | FALSE | FALSE |
| robust_down | BP | GO:0015748 | organophosphate ester transport | 28/1829 | 114/10880 | 0.0215444493513618 | 0.294478905855617 | 0.272020103216133 | CALHM2/PLTP/PITPNC1/ATP11C/TMEM63B/SLC25A36/S | 28 | FALSE | FALSE |
| robust_down | BP | GO:0044283 | small molecule biosynthetic process | 89/1829 | 433/10880 | 0.0216248508749856 | 0.294795916822224 | 0.272312936944263 | SREBF1/PTH1R/ACSM3/GPR146/LSS/PLTP/APOB/DPYD/ | 89 | FALSE | FALSE |
| robust_down | BP | GO:0015908 | fatty acid transport | 18/1829 | 66/10880 | 0.0217982077290683 | 0.295219002337973 | 0.272703755313167 | IRS2/SLC27A4/ACSL1/ANXA1/SLCO4A1/TMEM135/PLIN2 | 18 | FALSE | FALSE |
| robust_down | BP | GO:0035357 | peroxisome proliferator activated receptor signaling pa | 8/1829 | 22/10880 | 0.0218850492709306 | 0.295219002337973 | 0.272703755313167 | ASXL1/JUND/RXRA/BMP2/NCOA1/SIRT1/PPARG/ACTN4 | 8 | FALSE | FALSE |
| robust_down | BP | GO:0048011 | neurotrophin TRK receptor signaling pathway | 8/1829 | 22/10880 | 0.0218850492709306 | 0.295219002337973 | 0.272703755313167 | SPRY2/CYFIP1/RAF1/NGF/DOCK3/SOS1/CD2AP/CYFIP2 | 8 | FALSE | FALSE |
| robust_down | BP | GO:0051043 | regulation of membrane protein ectodomain proteolysis | 8/1829 | 22/10880 | 0.0218850492709306 | 0.295219002337973 | 0.272703755313167 | TIMP3/TNFRSF1B/RGMA/FURIN/TIMP4/NRDC/TIMP1/S | 8 | FALSE | FALSE |
| robust_down | BP | GO:1990823 | response to leukemia inhibitory factor | 22/1829 | 85/10880 | 0.0220124866675806 | 0.296162777540582 | 0.273575552317712 | KLF4/SPRY2/EPS8/ICAM1/SOX17/GFPT2/RNF125/RIF1 | 22 | FALSE | FALSE |
| robust_down | BP | GO:0042110 | T cell activation | 77/1829 | 369/10880 | 0.0223475205880147 | 0.299887431224062 | 0.277016140622266 | GSN/BRD2/ZFP36L2/STAT6/MALT1/LRRC32/ICAM1/HES | 77 | FALSE | FALSE |
| robust_down | BP | GO:0022409 | positive regulation of cell-cell adhesion | 48/1829 | 216/10880 | 0.0226439882150097 | 0.301637214032201 | 0.278632474052645 | BRD2/RELA/MALT1/HES1/EP300/VCAM1/ADA/PTPN23/ | 48 | FALSE | FALSE |
| robust_down | BP | GO:0002287 | alpha-beta T cell activation involved in immune respons | 16/1829 | 57/10880 | 0.0227120588093332 | 0.301637214032201 | 0.278632474052645 | BRD2/STAT6/MALT1/EP300/RARA/NFKBIZ/ANXA1/BCL3/ | 16 | FALSE | FALSE |
| robust_down | BP | GO:0002293 | alpha-beta T cell differentiation involved in immune res | 16/1829 | 57/10880 | 0.0227120588093332 | 0.301637214032201 | 0.278632474052645 | BRD2/STAT6/MALT1/EP300/RARA/NFKBIZ/ANXA1/BCL3/ | 16 | FALSE | FALSE |
| robust_down | BP | GO:0002294 | CD4-positive, alpha-beta T cell differentiation involved | 16/1829 | 57/10880 | 0.0227120588093332 | 0.301637214032201 | 0.278632474052645 | BRD2/STAT6/MALT1/EP300/RARA/NFKBIZ/ANXA1/BCL3/ | 16 | FALSE | FALSE |
| robust_down | BP | GO:0031663 | lipopolysaccharide-mediated signaling pathway | 14/1829 | 48/10880 | 0.0231218835567387 | 0.306290658015102 | 0.282931017300967 | MALT1/SASH1/CD55/PTAFR/BCL10/GSK3A/IRAK1/MTDH | 14 | FALSE | FALSE |
| robust_down | BP | GO:1901342 | regulation of vasculature development | 50/1829 | 227/10880 | 0.0237223394632847 | 0.31343901347258 | 0.289534194474962 | DCN/GATA2/KLF4/RELA/SPRY2/FBLN5/SASH1/ID1/SP1 | 50 | FALSE | FALSE |
| robust_down | BP | GO:0061458 | reproductive system development | 44/1829 | 196/10880 | 0.023938222906124 | 0.315482513133649 | 0.291421844074553 | GFRA1/MMP2/NUPR1/AXL/WDR19/PTCH1/C3/ADAM15 | 44 | FALSE | FALSE |
| robust_down | BP | GO:0045765 | regulation of angiogenesis | 49/1829 | 222/10880 | 0.0241009573783612 | 0.316723240733383 | 0.292567946029673 | DCN/GATA2/KLF4/RELA/SPRY2/FBLN5/SASH1/ID1/SP1 | 49 | FALSE | FALSE |
| robust_down | BP | GO:1905475 | regulation of protein localization to membrane | 33/1829 | 140/10880 | 0.0241552947037104 | 0.316723240733383 | 0.292567946029673 | GSN/PID1/RACK1/EGFR/NLGN2/CNST/STX8/WNK3/PPP2 | 33 | FALSE | FALSE |
| robust_down | BP | GO:0002819 | regulation of adaptive immune response | 31/1829 | 130/10880 | 0.0242367259426812 | 0.316984387773188 | 0.292809176363356 | BRD2/STAT6/MALT1/C3/EP300/ADA/TNFRSF1B/NFKBIZ/ | 31 | FALSE | FALSE |
| robust_down | BP | GO:0015749 | monosaccharide transmembrane transport | 21/1829 | 81/10880 | 0.0244168243224651 | 0.318531381604209 | 0.294238186771984 | PID1/IRS1/IRS2/C3/SLC27A4/ACACB/KLF15/SLC2A8/YE | 21 | FALSE | FALSE |
| robust_down | BP | GO:0034612 | response to tumor necrosis factor | 41/1829 | 181/10880 | 0.0248399826372029 | 0.319676634919751 | 0.295296095908794 | PID1/SMPD4/RELA/ZFP36L2/HES1/BIRC2/AKAP12/VCA | 41 | FALSE | FALSE |
| robust_down | BP | GO:0034599 | cellular response to oxidative stress | 47/1829 | 212/10880 | 0.0248542737966354 | 0.319676634919751 | 0.295296095908794 | KLF4/MMP2/RELA/RACK1/AIFM2/FBLN5/OXR1/ATF4/FO | 47 | FALSE | FALSE |
| robust_down | BP | GO:0015918 | sterol transport | 22/1829 | 86/10880 | 0.0250288973657105 | 0.319676634919751 | 0.295296095908794 | PTCH1/PLTP/APOB/RXRA/TSKU/SOAT1/NPC1/SERAC1/S | 22 | FALSE | FALSE |
| robust_down | BP | GO:0045596 | negative regulation of cell differentiation | 92/1829 | 452/10880 | 0.0250917505535529 | 0.319676634919751 | 0.295296095908794 | GATA2/ASXL1/NEGR1/ZFP36L2/SPRY2/VASN/EGFR/PTC | 92 | FALSE | FALSE |
| robust_down | BP | GO:0051056 | regulation of small GTPase mediated signal transduction | 55/1829 | 254/10880 | 0.0252084370101179 | 0.319676634919751 | 0.295296095908794 | ARHGAP21/SPRY2/EPS8/PLXNB1/RIPOR1/LPAR1/DENN | 55 | FALSE | FALSE |
| robust_down | BP | GO:0002467 | germinal center formation | 5/1829 | 11/10880 | 0.0253110939350395 | 0.319676634919751 | 0.295296095908794 | ADA/BCL3/PKN1/BCL6/ADAM17 | 5 | FALSE | FALSE |
| robust_down | BP | GO:0031048 | regulatory ncRNA-mediated heterochromatin formation | 5/1829 | 11/10880 | 0.0253110939350395 | 0.319676634919751 | 0.295296095908794 | HNRNPK/HNRNPU/NRDE2/SPEN/TDRD9 | 5 | FALSE | FALSE |
| robust_down | BP | GO:0042573 | retinoic acid metabolic process | 5/1829 | 11/10880 | 0.0253110939350395 | 0.319676634919751 | 0.295296095908794 | ADH1B/RDH10/AKR1C3/ALDH1A3/ADH1C | 5 | FALSE | FALSE |
| robust_down | BP | GO:0042574 | retinal metabolic process | 5/1829 | 11/10880 | 0.0253110939350395 | 0.319676634919751 | 0.295296095908794 | AKR1C1/RDH10/AKR1C3/ALDH1A3/RDH11 | 5 | FALSE | FALSE |
| robust_down | BP | GO:0046642 | negative regulation of alpha-beta T cell proliferation | 5/1829 | 11/10880 | 0.0253110939350395 | 0.319676634919751 | 0.295296095908794 | VSIR/SLC4A2/CBLB/ITCH/ZBTB7B | 5 | FALSE | FALSE |
| robust_down | BP | GO:0090085 | regulation of protein deubiquitination | 5/1829 | 11/10880 | 0.0253110939350395 | 0.319676634919751 | 0.295296095908794 | UBXN1/ZC3H12A/ITCH/OTUD4/TANK | 5 | FALSE | FALSE |
| robust_down | BP | GO:0098856 | intestinal lipid absorption | 5/1829 | 11/10880 | 0.0253110939350395 | 0.319676634919751 | 0.295296095908794 | AKR1C1/NPC1/LDLR/LPCAT3/CD36 | 5 | FALSE | FALSE |
| robust_down | BP | GO:2000644 | regulation of receptor catabolic process | 5/1829 | 11/10880 | 0.0253110939350395 | 0.319676634919751 | 0.295296095908794 | ANXA2/MYLIP/FURIN/ITCH/GIT1 | 5 | FALSE | FALSE |
| robust_down | BP | GO:0010720 | positive regulation of cell development | 65/1829 | 307/10880 | 0.0253998392656048 | 0.320013133828023 | 0.295606931306305 | BRD2/RELA/KLF10/KDM1A/AXL/MALT1/PLXNB1/CTNNB | 65 | FALSE | FALSE |
| robust_down | BP | GO:1902414 | protein localization to cell junction | 23/1829 | 91/10880 | 0.0255323054501093 | 0.320897487766861 | 0.296423838884196 | GPSM2/NLGN2/BAIAP2/DVL1/ARHGAP44/EPB41L3/DLG | 23 | FALSE | FALSE |
| robust_down | BP | GO:0050790 | regulation of catalytic activity | 86/1829 | 420/10880 | 0.0258049708993803 | 0.322940154988051 | 0.298310719530976 | GPRC5A/TBC1D2/RACK1/RPS2/SASH1/PLXNB1/RIPOR1/ | 86 | FALSE | FALSE |
| robust_down | BP | GO:0006862 | nucleotide transport | 10/1829 | 31/10880 | 0.0260745782553764 | 0.322940154988051 | 0.298310719530976 | CALHM2/SLC25A36/SLC25A4/LRRC8A/SLC25A33/LRRC8C | 10 | FALSE | FALSE |
| robust_down | BP | GO:0030195 | negative regulation of blood coagulation | 10/1829 | 31/10880 | 0.0260745782553764 | 0.322940154988051 | 0.298310719530976 | SERPING1/THBD/PDGFRA/ANXA2/TFPI/PRKCD/TMX1/C | 10 | FALSE | FALSE |
| robust_down | BP | GO:1900047 | negative regulation of hemostasis | 10/1829 | 31/10880 | 0.0260745782553764 | 0.322940154988051 | 0.298310719530976 | SERPING1/THBD/PDGFRA/ANXA2/TFPI/PRKCD/TMX1/C | 10 | FALSE | FALSE |
| robust_down | BP | GO:1901889 | negative regulation of cell junction assembly | 10/1829 | 31/10880 | 0.0260745782553764 | 0.322940154988051 | 0.298310719530976 | NEGR1/PTPN13/ARHGAP6/APOD/ACVRL1/RPS6/MMP14 | 10 | FALSE | FALSE |
| robust_down | BP | GO:0019915 | lipid storage | 19/1829 | 72/10880 | 0.0262619417174785 | 0.322940154988051 | 0.298310719530976 | NEGR1/AUP1/APOB/C3/ACACB/SOAT1/NPC1/PLIN2/SIR | 19 | FALSE | FALSE |
| robust_down | BP | GO:0170062 | nutrient storage | 19/1829 | 72/10880 | 0.0262619417174785 | 0.322940154988051 | 0.298310719530976 | NEGR1/AUP1/APOB/C3/ACACB/SOAT1/NPC1/PLIN2/SIR | 19 | FALSE | FALSE |
| robust_down | BP | GO:0044093 | positive regulation of molecular function | 75/1829 | 361/10880 | 0.0262630375233574 | 0.322940154988051 | 0.298310719530976 | TBC1D2/RELA/RACK1/RPS2/SASH1/SKI/PLXNB1/RIPOR | 75 | FALSE | FALSE |
| robust_down | BP | GO:0006338 | chromatin remodeling | 99/1829 | 491/10880 | 0.0262839298632291 | 0.322940154988051 | 0.298310719530976 | BRD2/BRPF3/KDM1A/KDM7A/CREBBP/EP300/CECR2/JA | 99 | FALSE | FALSE |
| robust_down | BP | GO:0015931 | nucleobase-containing compound transport | 43/1829 | 192/10880 | 0.0263215340762626 | 0.322940154988051 | 0.298310719530976 | CALHM2/POM121/AHCTF1/NUP205/NUP214/HNRNPA2 | 43 | FALSE | FALSE |
| robust_down | BP | GO:0060041 | retina development in camera-type eye | 26/1829 | 106/10880 | 0.0264986451307485 | 0.324177973915275 | 0.299454134647139 | TTLL5/SKI/HES1/PDGFRB/SERPINF1/PDGFRA/DRAM2/T | 26 | FALSE | FALSE |
| robust_down | BP | GO:0048844 | artery morphogenesis | 16/1829 | 58/10880 | 0.0266196795412055 | 0.324177973915275 | 0.299454134647139 | APOB/HES1/PDGFRB/ZMIZ1/TGFBR2/ACVRL1/LDLR/PKD | 16 | FALSE | FALSE |
| robust_down | BP | GO:0071277 | cellular response to calcium ion | 16/1829 | 58/10880 | 0.0266196795412055 | 0.324177973915275 | 0.299454134647139 | JUND/MCOLN1/CPNE8/FOS/ADCY1/PKD2/SLC25A24/JU | 16 | FALSE | FALSE |
| robust_down | BP | GO:0002263 | cell activation involved in immune response | 42/1829 | 187/10880 | 0.0266740657752914 | 0.324177973915275 | 0.299454134647139 | GATA2/BRD2/STAT6/MALT1/PHF14/ICAM1/ANXA3/EP30 | 42 | FALSE | FALSE |
| robust_down | BP | GO:0002822 | regulation of adaptive immune response based on soma | 29/1829 | 121/10880 | 0.0268341792239484 | 0.32535653068472 | 0.300542807308222 | BRD2/STAT6/MALT1/C3/EP300/ADA/TNFRSF1B/NFKBIZ/ | 29 | FALSE | FALSE |
| robust_down | BP | GO:0002821 | positive regulation of adaptive immune response | 20/1829 | 77/10880 | 0.027097056297593 | 0.327772608219476 | 0.302774619663246 | BRD2/STAT6/MALT1/C3/EP300/ADA/NFKBIZ/CD55/RIF1/ | 20 | FALSE | FALSE |
| robust_down | BP | GO:0010543 | regulation of platelet activation | 12/1829 | 40/10880 | 0.0275582451387589 | 0.328565036345952 | 0.303506612266007 | THBD/FUNDC2/PDGFRA/MMRN1/GNAQ/PRKCD/TMX1/C | 12 | FALSE | FALSE |
| robust_down | BP | GO:0033344 | cholesterol efflux | 12/1829 | 40/10880 | 0.0275582451387589 | 0.328565036345952 | 0.303506612266007 | PTCH1/PLTP/APOB/RXRA/TSKU/SOAT1/NPC1/SIRT1/AB | 12 | FALSE | FALSE |
| robust_down | BP | GO:0001501 | skeletal system development | 70/1829 | 335/10880 | 0.0275673486581754 | 0.328565036345952 | 0.303506612266007 | PRELP/ASXL1/PTH1R/MMP2/WDR19/FBLN5/SKI/PLXNB | 70 | FALSE | FALSE |
| robust_down | BP | GO:0032570 | response to progesterone | 9/1829 | 27/10880 | 0.0275885721402877 | 0.328565036345952 | 0.303506612266007 | SREBF1/RELA/NCOA1/FOS/DSG2/ERRFI1/ABCB1/VPS54/ | 9 | FALSE | FALSE |
| robust_down | BP | GO:0070498 | interleukin-1-mediated signaling pathway | 9/1829 | 27/10880 | 0.0275885721402877 | 0.328565036345952 | 0.303506612266007 | RELA/TNIP2/RPS6KA5/EGR1/IL1R1/IRAK1/RPS6KA4/OTU | 9 | FALSE | FALSE |
| robust_down | BP | GO:0099010 | modification of postsynaptic structure | 9/1829 | 27/10880 | 0.0275885721402877 | 0.328565036345952 | 0.303506612266007 | CYFIP1/BAIAP2/AGAP1/ARHGAP44/CAP1/RAP1B/RHOB | 9 | FALSE | FALSE |
| robust_down | BP | GO:0043535 | regulation of blood vessel endothelial cell migration | 21/1829 | 82/10880 | 0.027788386774159 | 0.328565036345952 | 0.303506612266007 | GATA2/KLF4/SP1/JUP/TGFBR3/MMRN2/ANXA1/MMRN1 | 21 | FALSE | FALSE |
| robust_down | BP | GO:0051851 | host-mediated perturbation of symbiont process | 21/1829 | 82/10880 | 0.027788386774159 | 0.328565036345952 | 0.303506612266007 | GSN/SP1/EP300/TAF11/IGF2R/YTHDC2/FASN/ZC3H12A | 21 | FALSE | FALSE |

| set | ONTOLOGY | ID | Description | GeneRatio | BgRatio | pvalue | p.adjust | qvalue | geneID | Count | contains_NPPA | contains_NPPB |
|---|---|---|---|---|---|---|---|---|---|---|---|---|
| robust_down | BP | GO:0006835 | dicarboxylic acid transport | 17/1829 | 63/10880 | 0.0279860850024945 | 0.328565036345952 | 0.303506612266007 | SLC1A5/SLC25A13/SLC1A1/LRRC8A/CLN8/PSEN1/LRRC8 | 17 | FALSE | FALSE |
| robust_down | BP | GO:1905954 | positive regulation of lipid localization | 17/1829 | 63/10880 | 0.0279860850024945 | 0.328565036345952 | 0.303506612266007 | PTCH1/PLTP/APOB/C3/RXRA/ACACB/ACSL1/PLIN2/ANXA | 17 | FALSE | FALSE |
| robust_down | BP | GO:0030335 | positive regulation of cell migration | 87/1829 | 427/10880 | 0.028098837821974 | 0.328565036345952 | 0.303506612266007 | GATA2/MMP2/RACK1/SPRY2/EGFR/SASH1/IRS2/SP1/R | 87 | FALSE | FALSE |
| robust_down | BP | GO:0055082 | intracellular chemical homeostasis | 96/1829 | 476/10880 | 0.0281522702048991 | 0.328565036345952 | 0.303506612266007 | SCARA5/PTH1R/HIF3A/RACK1/SLC9A7/IRS2/ATP6V0A1 | 96 | FALSE | FALSE |
| robust_down | BP | GO:2000147 | positive regulation of cell motility | 89/1829 | 438/10880 | 0.0283095012820843 | 0.328565036345952 | 0.303506612266007 | GATA2/MMP2/RACK1/SPRY2/EGFR/SASH1/IRS2/SP1/RI | 89 | FALSE | FALSE |
| robust_down | BP | GO:0046632 | alpha-beta T cell differentiation | 22/1829 | 87/10880 | 0.0283517256224231 | 0.328565036345952 | 0.303506612266007 | BRD2/STAT6/MALT1/EP300/ADA/RARA/NFKBIZ/ANXA1/ | 22 | FALSE | FALSE |
| robust_down | BP | GO:0006144 | purine nucleobase metabolic process | 6/1829 | 15/10880 | 0.0283932447232159 | 0.328565036345952 | 0.303506612266007 | KDM1A/DPYD/ADA/GMPS/SHMT1/GMPR | 6 | FALSE | FALSE |
| robust_down | BP | GO:0010544 | negative regulation of platelet activation | 6/1829 | 15/10880 | 0.0283932447232159 | 0.328565036345952 | 0.303506612266007 | THBD/PDGFRA/PRKCD/TMX1/CD9/PDGFB | 6 | FALSE | FALSE |
| robust_down | BP | GO:0045672 | positive regulation of osteoclast differentiation | 6/1829 | 15/10880 | 0.0283932447232159 | 0.328565036345952 | 0.303506612266007 | KLF10/CSF1/PPP3CA/FOS/CORO1C/SLC9B2 | 6 | FALSE | FALSE |
| robust_down | BP | GO:0071895 | odontoblast differentiation | 6/1829 | 15/10880 | 0.0283932447232159 | 0.328565036345952 | 0.303506612266007 | BMP2/MSX1/FAM20C/CEBPB/NFE2L1/TUBB | 6 | FALSE | FALSE |
| robust_down | BP | GO:0030574 | collagen catabolic process | 8/1829 | 23/10880 | 0.0287389417474062 | 0.328565036345952 | 0.303506612266007 | PEPD/MMP2/ADAM15/CST3/RETREG2/VSIR/MMP14/FU | 8 | FALSE | FALSE |
| robust_down | BP | GO:0035640 | exploration behavior | 8/1829 | 23/10880 | 0.0287389417474062 | 0.328565036345952 | 0.303506612266007 | NLGN2/ABL2/DPP4/CHL1/NAGLU/PRKCE/VPS13A/ITGA3 | 8 | FALSE | FALSE |
| robust_down | BP | GO:1902894 | negative regulation of miRNA transcription | 8/1829 | 23/10880 | 0.0287389417474062 | 0.328565036345952 | 0.303506612266007 | RELA/RARA/NFATC4/SMAD3/NCOR2/NFATC3/PPARG/P | 8 | FALSE | FALSE |
| robust_down | BP | GO:1904292 | regulation of ERAD pathway | 8/1829 | 23/10880 | 0.0287389417474062 | 0.328565036345952 | 0.303506612266007 | UBXN1/BAG6/USP25/TMX1/UBXN2A/XBP1/BCAP31/SGT | 8 | FALSE | FALSE |
| robust_down | BP | GO:0007200 | phospholipase C-activating G protein-coupled receptor s | 18/1829 | 68/10880 | 0.0291337477674834 | 0.328565036345952 | 0.303506612266007 | PTH1R/LPAR1/GPR4/AGTR1/ABL2/PTAFR/GNAQ/PKD2/ | 18 | FALSE | FALSE |
| robust_down | BP | GO:0043367 | CD4-positive, alpha-beta T cell differentiation | 18/1829 | 68/10880 | 0.0291337477674834 | 0.328565036345952 | 0.303506612266007 | BRD2/STAT6/MALT1/EP300/RARA/NFKBIZ/ANXA1/BCL3/ | 18 | FALSE | FALSE |
| robust_down | BP | GO:0001919 | regulation of receptor recycling | 7/1829 | 19/10880 | 0.0291971110640546 | 0.328565036345952 | 0.303506612266007 | ANXA2/LDLR/PSEN1/KIF16B/ECE1/EPS15/OPTN | 7 | FALSE | FALSE |
| robust_down | BP | GO:0015740 | C4-dicarboxylate transport | 7/1829 | 19/10880 | 0.0291971110640546 | 0.328565036345952 | 0.303506612266007 | SLC1A5/SLC25A13/SLC1A1/LRRC8A/LRRC8C/SLC25A12/S | 7 | FALSE | FALSE |
| robust_down | BP | GO:0032482 | Rab protein signal transduction | 7/1829 | 19/10880 | 0.0291971110640546 | 0.328565036345952 | 0.303506612266007 | DENND4B/DENND1A/DENND4C/MADD/DENND3/CD2AP | 7 | FALSE | FALSE |
| robust_down | BP | GO:0044058 | regulation of digestive system process | 7/1829 | 19/10880 | 0.0291971110640546 | 0.328565036345952 | 0.303506612266007 | NEGR1/WNK3/PPP3CA/ABCB1/PTGER3/SGK1/LPCAT3 | 7 | FALSE | FALSE |
| robust_down | BP | GO:0090630 | activation of GTPase activity | 7/1829 | 19/10880 | 0.0291971110640546 | 0.328565036345952 | 0.303506612266007 | EPHA2/SYDE2/RALGAPA1/CORO1C/BCR/RANGAP1/RAL | 7 | FALSE | FALSE |
| robust_down | BP | GO:0014074 | response to purine-containing compound | 25/1829 | 102/10880 | 0.029408351151001 | 0.328565036345952 | 0.303506612266007 | SREBF1/RELA/KDM1A/THBD/BIRC2/ADA/CRTC2/AREG/K | 25 | FALSE | FALSE |
| robust_down | BP | GO:0010611 | regulation of cardiac muscle hypertrophy | 15/1829 | 54/10880 | 0.0294126997841811 | 0.328565036345952 | 0.303506612266007 | ACACB/TNFRSF1B/PPP3CA/FOXO1/LMCD1/SMAD3/MLIP | 15 | FALSE | FALSE |
| robust_down | BP | GO:0010632 | regulation of epithelial cell migration | 15/1829 | 54/10880 | 0.0294126997841811 | 0.328565036345952 | 0.303506612266007 | SASH1/IRS2/CTSH/PTPN23/TGFBR2/PTPRG/RAB11A/CD6 | 15 | FALSE | FALSE |
| robust_down | BP | GO:0043433 | negative regulation of DNA-binding transcription factor a | 15/1829 | 54/10880 | 0.0294126997841811 | 0.328565036345952 | 0.303506612266007 | NUPR1/ID1/PBX1/BCL3/SIRT1/BRMS1/ARRB2/CMKLR1/I | 15 | FALSE | FALSE |
| robust_down | BP | GO:0046626 | regulation of insulin receptor signaling pathway | 15/1829 | 54/10880 | 0.0294126997841811 | 0.328565036345952 | 0.303506612266007 | PID1/TNS2/IRS1/RELA/SLC27A4/PIP4K2C/ZNF592/PRKC | 15 | FALSE | FALSE |
| robust_down | BP | GO:0016032 | viral process | 64/1829 | 304/10880 | 0.0294384845671985 | 0.328565036345952 | 0.303506612266007 | NMT2/MGAT1/EGFR/AXL/ILF3/ICAM1/PTBP1/HCFC1/EI | 64 | FALSE | FALSE |
| robust_down | BP | GO:0003007 | heart morphogenesis | 46/1829 | 209/10880 | 0.0294579947199359 | 0.328565036345952 | 0.303506612266007 | ASXL1/SOX18/PTCH1/ADAMTS5/HES1/ADAM15/NACA/T | 46 | FALSE | FALSE |
| robust_down | BP | GO:0050796 | regulation of insulin secretion | 27/1829 | 112/10880 | 0.0296955077913688 | 0.329016811557781 | 0.303923932275381 | SREBF1/IRS1/NLGN2/IRS2/PIM3/DOC2B/JAGN1/RPH3AL | 27 | FALSE | FALSE |
| robust_down | BP | GO:0045580 | regulation of T cell differentiation | 28/1829 | 117/10880 | 0.0297409665341204 | 0.329016811557781 | 0.303923932275381 | BRD2/MALT1/EP300/ADA/RARA/NFKBIZ/ANXA1/ZMIZ1/ | 28 | FALSE | FALSE |
| robust_down | BP | GO:0002204 | somatic recombination of immunoglobulin genes involv | 11/1829 | 36/10880 | 0.0299454462683096 | 0.329016811557781 | 0.303923932275381 | STAT6/MSH6/NFKBIZ/RIF1/MAD2L2/EXOSC6/LIG4/IL27 | 11 | FALSE | FALSE |
| robust_down | BP | GO:0002208 | somatic diversification of immunoglobulins involved in | 11/1829 | 36/10880 | 0.0299454462683096 | 0.329016811557781 | 0.303923932275381 | STAT6/MSH6/NFKBIZ/RIF1/MAD2L2/EXOSC6/LIG4/IL27 | 11 | FALSE | FALSE |
| robust_down | BP | GO:0045190 | isotype switching | 11/1829 | 36/10880 | 0.0299454462683096 | 0.329016811557781 | 0.303923932275381 | STAT6/MSH6/NFKBIZ/RIF1/MAD2L2/EXOSC6/LIG4/IL27 | 11 | FALSE | FALSE |
| robust_down | BP | GO:0046460 | neutral lipid biosynthetic process | 11/1829 | 36/10880 | 0.0299454462683096 | 0.329016811557781 | 0.303923932275381 | SREBF1/C3/LPIN2/DAGLA/ACSL1/SIRT1/PCK2/GPAT4/LD | 11 | FALSE | FALSE |
| robust_down | BP | GO:0046463 | acylglycerol biosynthetic process | 11/1829 | 36/10880 | 0.0299454462683096 | 0.329016811557781 | 0.303923932275381 | SREBF1/C3/LPIN2/DAGLA/ACSL1/SIRT1/PCK2/GPAT4/LD | 11 | FALSE | FALSE |
| robust_down | BP | GO:0043502 | regulation of muscle adaptation | 19/1829 | 73/10880 | 0.0300875159309056 | 0.329874403387142 | 0.304716118789597 | KLF4/ACACB/TNFRSF1B/PPP3CA/GTF2IRD1/FOXO1/LM | 19 | FALSE | FALSE |
| robust_down | BP | GO:0071385 | cellular response to glucocorticoid stimulus | 13/1829 | 45/10880 | 0.0302406798520393 | 0.330148778130421 | 0.30496956799938 | ZFP36L2/SERPINF1/ANXA1/PCK2/ETNPPL/ZFP36/ERRF | 13 | FALSE | FALSE |
| robust_down | BP | GO:0140467 | integrated stress response signaling | 13/1829 | 45/10880 | 0.0302406798520393 | 0.330148778130421 | 0.30496956799938 | ATF4/MAFB/FOS/KCMF1/AKT3/NCK1/NCK2/JUNB/CREB | 13 | FALSE | FALSE |
| robust_down | BP | GO:0045862 | positive regulation of proteolysis | 38/1829 | 168/10880 | 0.030492748291916 | 0.332196896296498 | 0.306861483867908 | GSN/NUPR1/RACK1/KEAP1/TNFRSF1B/ENO1/DVL1/RGM | 38 | FALSE | FALSE |
| robust_down | BP | GO:0050817 | coagulation | 37/1829 | 163/10880 | 0.0308505270057894 | 0.334889368352229 | 0.309348611169534 | SERPING1/PROCR/AXL/THBD/FUNDC2/PDGFRA/MMRN1 | 37 | FALSE | FALSE |
| robust_down | BP | GO:0019218 | regulation of steroid metabolic process | 20/1829 | 78/10880 | 0.0308698719129262 | 0.334889368352229 | 0.309348611169534 | SREBF1/GPR146/APOB/SNAI1/BMP2/ACADVL/AGTR1/EG | 20 | FALSE | FALSE |
| robust_down | BP | GO:0018105 | peptidyl-serine phosphorylation | 16/1829 | 59/10880 | 0.0310074207059717 | 0.335674871634186 | 0.310074207059717 | MORC3/SPRY2/EGFR/RIPK1/ULK1/RAF1/PRKCD/CDK2/A | 16 | FALSE | FALSE |
| robust_down | BP | GO:1902105 | regulation of leukocyte differentiation | 47/1829 | 215/10880 | 0.031233518695836 | 0.337413672619796 | 0.311680396210019 | GATA2/BRD2/ZFP36L2/KLF10/AXL/MALT1/CTNNBIP1/E | 47 | FALSE | FALSE |
| robust_down | BP | GO:0099003 | vesicle-mediated transport in synapse | 42/1829 | 189/10880 | 0.0313569938656079 | 0.338038889936146 | 0.312257930544548 | CADPS2/NLGN2/ATP6V0A1/AP2A2/LPAR1/DOC2B/RPH3 | 42 | FALSE | FALSE |
| robust_down | BP | GO:0008037 | cell recognition | 21/1829 | 83/10880 | 0.0315009147932959 | 0.338175445687195 | 0.312384071700184 | C3/C1R/C1S/YWHAZ/TUB/FOLR2/EMB/NCK2/CD9/TCP1/ | 21 | FALSE | FALSE |
| robust_down | BP | GO:0050864 | regulation of B cell activation | 21/1829 | 83/10880 | 0.0315009147932959 | 0.338175445687195 | 0.312384071700184 | ZFP36L2/STAT6/IRS2/TNIP2/ADA/CD320/RIF1/PKN1/M | 21 | FALSE | FALSE |
| robust_down | BP | GO:0008406 | gonad development | 33/1829 | 143/10880 | 0.0320907116554684 | 0.343790929647877 | 0.317571283742265 | GFRA1/MMP2/NUPR1/WDR19/ADAM15/HSD17B4/EIF2 | 33 | FALSE | FALSE |
| robust_down | BP | GO:0045732 | positive regulation of protein catabolic process | 40/1829 | 179/10880 | 0.0322804604383677 | 0.344428802408145 | 0.318160508337429 | NUPR1/RACK1/STX5/KEAP1/TNFRSF1B/SOX17/DVL1/RG | 40 | FALSE | FALSE |
| robust_down | BP | GO:0045619 | regulation of lymphocyte differentiation | 32/1829 | 138/10880 | 0.0323374576493466 | 0.344428802408145 | 0.318160508337429 | BRD2/ZFP36L2/AXL/MALT1/EP300/ADA/IL15RA/RARA/ | 32 | FALSE | FALSE |
| robust_down | BP | GO:0001953 | negative regulation of cell-matrix adhesion | 10/1829 | 32/10880 | 0.0323819757310254 | 0.344428802408145 | 0.318160508337429 | ADAM15/ARHGAP6/APOD/CASK/ACVRL1/MMP14/ACER | 10 | FALSE | FALSE |
| robust_down | BP | GO:0009749 | response to glucose | 31/1829 | 133/10880 | 0.0325512957059512 | 0.344428802408145 | 0.318160508337429 | SREBF1/RACK1/IRS2/PIM3/ICAM1/JAGN1/EIF2B5/UNC | 31 | FALSE | FALSE |
| robust_down | BP | GO:0021543 | pallium development | 31/1829 | 133/10880 | 0.0325512957059512 | 0.344428802408145 | 0.318160508337429 | EGFR/KDM1A/LHX6/PTPRS/EIF2B5/RARA/ZMIZ1/TSKU | 31 | FALSE | FALSE |
| robust_down | BP | GO:0031099 | regeneration | 31/1829 | 133/10880 | 0.0325512957059512 | 0.344428802408145 | 0.318160508337429 | KLF4/MMP2/PTCH1/PTPRS/ADAM15/NACA/TGFBR3/CEI | 31 | FALSE | FALSE |
| robust_down | BP | GO:0007009 | plasma membrane organization | 29/1829 | 123/10880 | 0.0328611793937467 | 0.345376225146035 | 0.319035674693407 | GSN/BAIAP2/EMP2/TMEM63B/SERPINA5/AHNAK/MAFB | 29 | FALSE | FALSE |
| robust_down | BP | GO:0030041 | actin filament polymerization | 29/1829 | 123/10880 | 0.0328611793937467 | 0.345376225146035 | 0.319035674693407 | GSN/EPS8/CDC42EP2/CYFIP1/ARHGAP6/BAIAP2/RAC1 | 29 | FALSE | FALSE |
| robust_down | BP | GO:0046822 | regulation of nucleocytoplasmic transport | 26/1829 | 108/10880 | 0.0329430856079597 | 0.345376225146035 | 0.319035674693407 | JUP/EP300/APOD/NUP214/PRKCD/PPP1CC/ZC3H12A/S | 26 | FALSE | FALSE |
| robust_down | BP | GO:0048754 | branching morphogenesis of an epithelial tube | 26/1829 | 108/10880 | 0.0329430856079597 | 0.345376225146035 | 0.319035674693407 | SPRY2/PTCH1/CTNNBIP1/CTSH/PBX1/LAMA5/CSF1/LG | 26 | FALSE | FALSE |
| robust_down | BP | GO:0046165 | alcohol biosynthetic process | 27/1829 | 113/10880 | 0.0329759562918396 | 0.345376225146035 | 0.319035674693407 | SREBF1/PTH1R/GPR146/LSS/APOB/IP6K1/CACNA1H/BM | 27 | FALSE | FALSE |
| robust_down | BP | GO:0060324 | face development | 12/1829 | 41/10880 | 0.0331880964461213 | 0.346893024314124 | 0.320436793272896 | MMP2/SKI/EP300/PDGFRA/RARA/ANKRD11/RAF1/MSX1 | 12 | FALSE | FALSE |
| robust_down | BP | GO:0072332 | intrinsic apoptotic signaling pathway by p53 class media | 18/1829 | 69/10880 | 0.033427384991112 | 0.348686872184615 | 0.322093831088447 | ZNF385A/NUPR1/KDM1A/EP300/BCL3/TOPORS/RRN3/B | 18 | FALSE | FALSE |
| robust_down | BP | GO:0014743 | regulation of muscle hypertrophy | 15/1829 | 55/10880 | 0.0343630910155619 | 0.356753865900836 | 0.329545585423632 | ACACB/TNFRSF1B/PPP3CA/FOXO1/LMCD1/SMAD3/MLIP | 15 | FALSE | FALSE |
| robust_down | BP | GO:0050810 | regulation of steroid biosynthetic process | 15/1829 | 55/10880 | 0.0343630910155619 | 0.356753865900836 | 0.329545585423632 | SREBF1/GPR146/APOB/SNAI1/BMP2/EGR1/SIRT1/MBTP | 15 | FALSE | FALSE |

| set | ONTOLOGY | ID | Description | GeneRatio | BgRatio | pvalue | p.adjust | qvalue | geneID | Count | contains_NPPA | contains_NPPB |
|---|---|---|---|---|---|---|---|---|---|---|---|---|
| robust_down | BP | GO:0046883 | regulation of hormone secretion | 35/1829 | 154/10880 | 0.0344084361251146 | 0.356753865900836 | 0.329545585423632 | SREBF1/IRS1/NLGN2/IRS2/PIM3/DOC2B/JAGN1/RPH3A | 35 | FALSE | FALSE |
| robust_down | BP | GO:0035176 | social behavior | 9/1829 | 28/10880 | 0.0347705785648185 | 0.359063710109237 | 0.331679266470012 | NEGR1/NLGN2/EIF4EBP2/DVL1/MECP2/CLN8/VPS13A/V | 9 | FALSE | FALSE |
| robust_down | BP | GO:0046633 | alpha-beta T cell proliferation | 9/1829 | 28/10880 | 0.0347705785648185 | 0.359063710109237 | 0.331679266470012 | ELF4/CD55/TGFBR2/VSIR/SLC4A2/CBLB/SH3RF1/ITCH/Z | 9 | FALSE | FALSE |
| robust_down | BP | GO:0003300 | cardiac muscle hypertrophy | 20/1829 | 79/10880 | 0.0350223618859661 | 0.359899721155706 | 0.332451518086777 | ACACB/TNFRSF1B/PPP3CA/KLF15/FOXO1/MYH6/LMCD1 | 20 | FALSE | FALSE |
| robust_down | BP | GO:0007613 | memory | 20/1829 | 79/10880 | 0.0350223618859661 | 0.359899721155706 | 0.332451518086777 | MUSK/EIF4EBP2/SERPINF1/NFATC4/YTHDF1/FOS/SLC1A | 20 | FALSE | FALSE |
| robust_down | BP | GO:0002274 | myeloid leukocyte activation | 33/1829 | 144/10880 | 0.0351378685812286 | 0.359899721155706 | 0.332451518086777 | GATA2/LTBR/JUND/CALHM2/ANXA3/TNIP2/CSF1/LCN10 | 33 | FALSE | FALSE |
| robust_down | BP | GO:0021700 | developmental maturation | 48/1829 | 222/10880 | 0.0354855460090266 | 0.359899721155706 | 0.332451518086777 | GATA2/PTH1R/MMP2/PALM/KDM1A/SOX18/AXL/LHX6/ | 48 | FALSE | FALSE |
| robust_down | BP | GO:0018209 | peptidyl-serine modification | 16/1829 | 60/10880 | 0.0359052237411489 | 0.359899721155706 | 0.332451518086777 | MORC3/SPRY2/EGFR/RIPK1/ULK1/RAF1/PRKCD/CDK2/A | 16 | FALSE | FALSE |
| robust_down | BP | GO:1904377 | positive regulation of protein localization to cell periphe | 16/1829 | 60/10880 | 0.0359052237411489 | 0.359899721155706 | 0.332451518086777 | GPSM2/RACK1/EGFR/CNST/WNK3/EPHA2/EZR/PDPK1/R | 16 | FALSE | FALSE |
| robust_down | BP | GO:0009755 | hormone-mediated signaling pathway | 38/1829 | 170/10880 | 0.0360260358892536 | 0.359899721155706 | 0.332451518086777 | ASXL1/RELA/KDM1A/RXRA/EP300/ACSL1/RARA/NCOA3 | 38 | FALSE | FALSE |
| robust_down | BP | GO:0042113 | B cell activation | 38/1829 | 170/10880 | 0.0360260358892536 | 0.359899721155706 | 0.332451518086777 | ZFP36L2/STAT6/MALT1/IRS2/PHF14/C3/EP300/TNIP2/ | 38 | FALSE | FALSE |
| robust_down | BP | GO:0009914 | hormone transport | 43/1829 | 196/10880 | 0.0360452727280003 | 0.359899721155706 | 0.332451518086777 | SREBF1/IRS1/NLGN2/IRS2/PIM3/DOC2B/JAGN1/RPH3A | 43 | FALSE | FALSE |
| robust_down | BP | GO:0048736 | appendage development | 29/1829 | 124/10880 | 0.0362360167570017 | 0.359899721155706 | 0.332451518086777 | WDR19/PTCH1/SKI/CREBBP/PBX1/ZNF219/RARA/PRKAB | 29 | FALSE | FALSE |
| robust_down | BP | GO:0060173 | limb development | 29/1829 | 124/10880 | 0.0362360167570017 | 0.359899721155706 | 0.332451518086777 | WDR19/PTCH1/SKI/CREBBP/PBX1/ZNF219/RARA/PRKAB | 29 | FALSE | FALSE |
| robust_down | BP | GO:0090276 | regulation of peptide hormone secretion | 29/1829 | 124/10880 | 0.0362360167570017 | 0.359899721155706 | 0.332451518086777 | SREBF1/IRS1/NLGN2/IRS2/PIM3/DOC2B/JAGN1/RPH3AL | 29 | FALSE | FALSE |
| robust_down | BP | GO:0002381 | immunoglobulin production involved in immunoglobuli | 11/1829 | 37/10880 | 0.036346711732881 | 0.359899721155706 | 0.332451518086777 | STAT6/MSH6/NFKBIZ/RIF1/MAD2L2/EXOSC6/LIG4/IL27 | 11 | FALSE | FALSE |
| robust_down | BP | GO:0043030 | regulation of macrophage activation | 11/1829 | 37/10880 | 0.036346711732881 | 0.359899721155706 | 0.332451518086777 | JUND/CALHM2/TNIP2/ZC3H12A/LDLR/ADGRF5/NR1D1/[illegible] | 11 | FALSE | FALSE |
| robust_down | BP | GO:0044794 | host-mediated activation of viral process | 11/1829 | 37/10880 | 0.036346711732881 | 0.359899721155706 | 0.332451518086777 | SP1/EP300/TAF11/IGF2R/YTHDC2/TBC1D20/CHD1/STO | 11 | FALSE | FALSE |
| robust_down | BP | GO:0045834 | positive regulation of lipid metabolic process | 24/1829 | 99/10880 | 0.036467407840232 | 0.359899721155706 | 0.332451518086777 | SREBF1/IRS1/GPR146/IRS2/RXRA/FUT1/AGTR1/PRKCD | 24 | FALSE | FALSE |
| robust_down | BP | GO:0071706 | tumor necrosis factor superfamily cytokine production | 27/1829 | 114/10880 | 0.0365236653423326 | 0.359899721155706 | 0.332451518086777 | AXL/AKAP12/RIPK1/ELF4/RARA/BCL3/NFATC4/AKAP8/ | 27 | FALSE | FALSE |
| robust_down | BP | GO:1903555 | regulation of tumor necrosis factor superfamily cytokine | 27/1829 | 114/10880 | 0.0365236653423326 | 0.359899721155706 | 0.332451518086777 | AXL/AKAP12/RIPK1/ELF4/RARA/BCL3/NFATC4/AKAP8/ | 27 | FALSE | FALSE |
| robust_down | BP | GO:0010811 | positive regulation of cell-substrate adhesion | 25/1829 | 104/10880 | 0.0365633792578067 | 0.359899721155706 | 0.332451518086777 | LIMS2/VIT/JUP/FBLN2/TEK/CSF1/EMP2/RAC1/FUT1/P | 25 | FALSE | FALSE |
| robust_down | BP | GO:0051048 | negative regulation of secretion | 25/1829 | 104/10880 | 0.0365633792578067 | 0.359899721155706 | 0.332451518086777 | SREBF1/IRS1/PIM3/JAGN1/ADA/TNFRSF1B/WNK3/NEO1 | 25 | FALSE | FALSE |
| robust_down | BP | GO:0007160 | cell-matrix adhesion | 42/1829 | 191/10880 | 0.0366540585785053 | 0.359899721155706 | 0.332451518086777 | FBLN5/CORO2B/JUP/ADAM15/SNED1/TEK/VCAM1/CSF1 | 42 | FALSE | FALSE |
| robust_down | BP | GO:0043921 | host-mediated perturbation of viral transcription | 8/1829 | 24/10880 | 0.036938897798807 | 0.359899721155706 | 0.332451518086777 | SP1/EP300/TAF11/PSMC3/CHD1/RRP1B/INPP5K/BRD4 | 8 | FALSE | FALSE |
| robust_down | BP | GO:0046640 | regulation of alpha-beta T cell proliferation | 8/1829 | 24/10880 | 0.036938897798807 | 0.359899721155706 | 0.332451518086777 | CD55/TGFBR2/VSIR/SLC4A2/CBLB/SH3RF1/ITCH/ZBTB7B | 8 | FALSE | FALSE |
| robust_down | BP | GO:0050892 | intestinal absorption | 8/1829 | 24/10880 | 0.036938897798807 | 0.359899721155706 | 0.332451518086777 | AKR1C1/NPC1/LDLR/EZR/ABCB1/SLC5A1/LPCAT3/CD36 | 8 | FALSE | FALSE |
| robust_down | BP | GO:0051346 | negative regulation of hydrolase activity | 8/1829 | 24/10880 | 0.036938897798807 | 0.359899721155706 | 0.332451518086777 | SH3BP4/SERPINB8/URI1/EPM2A/RRP1B/SERPINB9/GPS | 8 | FALSE | FALSE |
| robust_down | BP | GO:0060325 | face morphogenesis | 8/1829 | 24/10880 | 0.036938897798807 | 0.359899721155706 | 0.332451518086777 | MMP2/SKI/EP300/PDGFRA/ANKRD11/MSX1/CRISPLD2/ | 8 | FALSE | FALSE |
| robust_down | BP | GO:0101023 | vascular endothelial cell proliferation | 8/1829 | 24/10880 | 0.036938897798807 | 0.359899721155706 | 0.332451518086777 | SP1/AKT3/PPARG/PDPK1/CCL2/TGFBR1/FLT1/ADAM17 | 8 | FALSE | FALSE |
| robust_down | BP | GO:0006448 | regulation of translational elongation | 5/1829 | 12/10880 | 0.0375055599186133 | 0.359899721155706 | 0.332451518086777 | RACK1/EIF5AL1/ALKBH1/EIF5A/USP16 | 5 | FALSE | FALSE |
| robust_down | BP | GO:0009133 | nucleoside diphosphate biosynthetic process | 5/1829 | 12/10880 | 0.0375055599186133 | 0.359899721155706 | 0.332451518086777 | CMPK1/AK3/AK9/AK2/AK1 | 5 | FALSE | FALSE |
| robust_down | BP | GO:0021904 | dorsal/ventral neural tube patterning | 5/1829 | 12/10880 | 0.0375055599186133 | 0.359899721155706 | 0.332451518086777 | WDR19/PTCH1/GPR161/RNF220/PSEN1 | 5 | FALSE | FALSE |
| robust_down | BP | GO:0030728 | ovulation | 5/1829 | 12/10880 | 0.0375055599186133 | 0.359899721155706 | 0.332451518086777 | MMP2/SIRT1/NRIP1/FOXO3/ADAMTS1 | 5 | FALSE | FALSE |
| robust_down | BP | GO:0035739 | CD4-positive, alpha-beta T cell proliferation | 5/1829 | 12/10880 | 0.0375055599186133 | 0.359899721155706 | 0.332451518086777 | CD55/TGFBR2/VSIR/CBLB/ITCH | 5 | FALSE | FALSE |
| robust_down | BP | GO:0044406 | adhesion of symbiont to host | 5/1829 | 12/10880 | 0.0375055599186133 | 0.359899721155706 | 0.332451518086777 | ICAM1/DPP4/ZDHHC20/NECTIN2/ZDHHC9 | 5 | FALSE | FALSE |
| robust_down | BP | GO:0051044 | positive regulation of membrane protein ectodomain pr[illegible] | 5/1829 | 12/10880 | 0.0375055599186133 | 0.359899721155706 | 0.332451518086777 | TNFRSF1B/RGMA/FURIN/NRDC/SNX9 | 5 | FALSE | FALSE |
| robust_down | BP | GO:0070561 | vitamin D receptor signaling pathway | 5/1829 | 12/10880 | 0.0375055599186133 | 0.359899721155706 | 0.332451518086777 | RXRA/NCOA3/GPRIN3/KANK2/PIM1 | 5 | FALSE | FALSE |
| robust_down | BP | GO:0072170 | metanephric tubule development | 5/1829 | 12/10880 | 0.0375055599186133 | 0.359899721155706 | 0.332451518086777 | HES1/LGR4/OSR1/PKD2/PKD1 | 5 | FALSE | FALSE |
| robust_down | BP | GO:0072234 | metanephric nephron tubule development | 5/1829 | 12/10880 | 0.0375055599186133 | 0.359899721155706 | 0.332451518086777 | HES1/LGR4/OSR1/PKD2/PKD1 | 5 | FALSE | FALSE |
| robust_down | BP | GO:2000561 | regulation of CD4-positive, alpha-beta T cell proliferatio | 5/1829 | 12/10880 | 0.0375055599186133 | 0.359899721155706 | 0.332451518086777 | CD55/TGFBR2/VSIR/CBLB/ITCH | 5 | FALSE | FALSE |
| robust_down | BP | GO:0097190 | apoptotic signaling pathway | 96/1829 | 482/10880 | 0.0377501498679087 | 0.361573461467163 | 0.333997608496739 | LTBR/KLF4/MMP2/RELA/ZNF385A/NUPR1/RACK1/KDM1 | 96 | FALSE | FALSE |
| robust_down | BP | GO:2000134 | negative regulation of G1/S transition of mitotic cell cycl | 14/1829 | 51/10880 | 0.0380896412782719 | 0.364148277378359 | 0.336376052847077 | CTDSP2/KLF4/JADE1/CDK2/PKD2/RFWD3/FAM107A/RB | 14 | FALSE | FALSE |
| robust_down | BP | GO:0044057 | regulation of system process | 78/1829 | 384/10880 | 0.0383610729367644 | 0.365440192326277 | 0.337569438283151 | SREBF1/KLF4/MMP2/NEGR1/NLGN2/CORO2B/JUP/ACA[illegible] | 78 | FALSE | FALSE |
| robust_down | BP | GO:0010875 | positive regulation of cholesterol efflux | 7/1829 | 20/10880 | 0.0385793643752173 | 0.365440192326277 | 0.337569438283151 | PTCH1/PLTP/RXRA/SIRT1/ABCA1/PPARG/ABCG1 | 7 | FALSE | FALSE |
| robust_down | BP | GO:0031646 | positive regulation of nervous system process | 7/1829 | 20/10880 | 0.0385793643752173 | 0.365440192326277 | 0.337569438283151 | NLGN2/TPPP/TNFRSF1B/UNC13B/PARD3/NRDC/QKI | 7 | FALSE | FALSE |
| robust_down | BP | GO:0036120 | cellular response to platelet-derived growth factor stimu | 7/1829 | 20/10880 | 0.0385793643752173 | 0.365440192326277 | 0.337569438283151 | PDGFRB/ERRFI1/YES1/PDGFB/TLR4/IQGAP1/HAS2 | 7 | FALSE | FALSE |
| robust_down | BP | GO:1903672 | positive regulation of sprouting angiogenesis | 7/1829 | 20/10880 | 0.0385793643752173 | 0.365440192326277 | 0.337569438283151 | KLF4/FUT1/DSG2/JCAD/PDPK1/JMJD8/ITGA5 | 7 | FALSE | FALSE |
| robust_down | BP | GO:0001832 | blastocyst growth | 6/1829 | 16/10880 | 0.039128388662629 | 0.367148954465824 | 0.339147879537613 | PALB2/INTS1/ZPR1/PELO/TAF8/NDEL1 | 6 | FALSE | FALSE |
| robust_down | BP | GO:0050996 | positive regulation of lipid catabolic process | 6/1829 | 16/10880 | 0.039128388662629 | 0.367148954465824 | 0.339147879537613 | IRS1/IRS2/FUT1/PRKCD/CPT1A/PRKCE | 6 | FALSE | FALSE |
| robust_down | BP | GO:0062099 | negative regulation of programmed necrotic cell death | 6/1829 | 16/10880 | 0.039128388662629 | 0.367148954465824 | 0.339147879537613 | NUPR1/BIRC2/BIRC3/RIPK1/SLC25A4/RNF31 | 6 | FALSE | FALSE |
| robust_down | BP | GO:0090335 | regulation of brown fat cell differentiation | 6/1829 | 16/10880 | 0.039128388662629 | 0.367148954465824 | 0.339147879537613 | GATA2/SIRT1/HNRNPU/PIM1/RREB1/ZBTB7B | 6 | FALSE | FALSE |
| robust_down | BP | GO:0042098 | T cell proliferation | 31/1829 | 135/10880 | 0.0392003224992587 | 0.367148954465824 | 0.339147879537613 | MALT1/LRRC32/HES1/VCAM1/TNFRSF1B/ELF4/PPP3CA/ | 31 | FALSE | FALSE |
| robust_down | BP | GO:0062197 | cellular response to chemical stress | 56/1829 | 266/10880 | 0.0395357134123567 | 0.367148954465824 | 0.339147879537613 | KLF4/MMP2/RELA/RACK1/AIFM2/FBLN5/OXR1/ATF4/F[illegible] | 56 | FALSE | FALSE |
| robust_down | BP | GO:0002712 | regulation of B cell mediated immunity | 10/1829 | 33/10880 | 0.0396860018702627 | 0.367148954465824 | 0.339147879537613 | STAT6/C3/RIF1/MAD2L2/EXOSC6/IL27RA/TP53BP1/NEC | 10 | FALSE | FALSE |
| robust_down | BP | GO:0002889 | regulation of immunoglobulin mediated immune respon | 10/1829 | 33/10880 | 0.0396860018702627 | 0.367148954465824 | 0.339147879537613 | STAT6/C3/RIF1/MAD2L2/EXOSC6/IL27RA/TP53BP1/NEC | 10 | FALSE | FALSE |
| robust_down | BP | GO:0038179 | neurotrophin signaling pathway | 10/1829 | 33/10880 | 0.0396860018702627 | 0.367148954465824 | 0.339147879537613 | GFRA1/SPRY2/CYFIP1/RAF1/NGF/DOCK3/SOS1/CD2AP/[illegible] | 10 | FALSE | FALSE |
| robust_down | BP | GO:0042088 | T-helper 1 type immune response | 10/1829 | 33/10880 | 0.0396860018702627 | 0.367148954465824 | 0.339147879537613 | STAT6/NFKBIZ/ANXA1/BCL3/IL1R1/IL18R1/IL27RA/IL1R | 10 | FALSE | FALSE |
| robust_down | BP | GO:0048384 | retinoic acid receptor signaling pathway | 10/1829 | 33/10880 | 0.0396860018702627 | 0.367148954465824 | 0.339147879537613 | ASXL1/RXRA/RARA/NCOA3/THRA/CTBP2/PPARG/TGIF1/ | 10 | FALSE | FALSE |
| robust_down | BP | GO:0048821 | erythrocyte development | 10/1829 | 33/10880 | 0.0396860018702627 | 0.367148954465824 | 0.339147879537613 | PTBP3/RAC1/TMOD3/ADGRF5/G6PD/BCL6/SLC11A2/NC | 10 | FALSE | FALSE |
| robust_down | BP | GO:1904385 | cellular response to angiotensin | 10/1829 | 33/10880 | 0.0396860018702627 | 0.367148954465824 | 0.339147879537613 | RELA/PPP3CA/RAC1/AGTR1/PRKCD/FAM114A1/NONO/[illegible] | 10 | FALSE | FALSE |
| robust_down | BP | GO:0043086 | negative regulation of catalytic activity | 29/1829 | 125/10880 | 0.039865682161523 | 0.368150287057935 | 0.34007284424525 | GPRC5A/SH3BP4/NPM1/RPL5/DEPTOR/SERPINB8/DUSP | 29 | FALSE | FALSE |

| set | ONTOLOGY | ID | Description | GeneRatio | BgRatio | pvalue | p.adjust | qvalue | geneID | Count | contains_NPPA | contains_NPPB |
|---|---|---|---|---|---|---|---|---|---|---|---|---|
| robust_down | BP | GO:0017015 | regulation of transforming growth factor beta receptor | 28/1829 | 120/10880 | 0.0401339517963267 | 0.369553619207177 | 0.34136914951022 | SPRY2/VASN/CD109/SKI/LRRC32/CREBBP/EP300/ING1 | 28 | FALSE | FALSE |
| robust_down | BP | GO:0141193 | nuclear receptor-mediated signaling pathway | 36/1829 | 161/10880 | 0.0402332128029209 | 0.369553619207177 | 0.34136914951022 | ASXL1/JUND/KDM1A/RXRA/EP300/BMP2/RARA/NCOA3/ | 36 | FALSE | FALSE |
| robust_down | BP | GO:1901655 | cellular response to ketone | 22/1829 | 90/10880 | 0.0403315787949398 | 0.369553619207177 | 0.34136914951022 | SP1/PIM3/ADAM15/SERPINF1/FOS/AKAP8/RWDD1/SIRT | 22 | FALSE | FALSE |
| robust_down | BP | GO:0017157 | regulation of exocytosis | 27/1829 | 115/10880 | 0.0403503056998793 | 0.369553619207177 | 0.34136914951022 | CADPS2/GATA2/DOC2B/RPH3AL/DVL1/PPP3CA/SYN1/A[illegible] | 27 | FALSE | FALSE |
| robust_down | BP | GO:0010565 | regulation of ketone metabolic process | 23/1829 | 95/10880 | 0.0405196574523685 | 0.369553619207177 | 0.34136914951022 | SREBF1/IRS1/IRS2/ACACB/ADCK2/BMP2/ACADVL/WDTC | 23 | FALSE | FALSE |
| robust_down | BP | GO:0010595 | positive regulation of endothelial cell migration | 23/1829 | 95/10880 | 0.0405196574523685 | 0.369553619207177 | 0.34136914951022 | GATA2/SASH1/SP1/ANXA3/TEK/TGFBR3/TMEM201/ANX | 23 | FALSE | FALSE |
| robust_down | BP | GO:0021987 | cerebral cortex development | 23/1829 | 95/10880 | 0.0405196574523685 | 0.369553619207177 | 0.34136914951022 | EGFR/KDM1A/LHX6/PTPRS/ZMIZ1/ATIC/RAC1/NCOA1/ | 23 | FALSE | FALSE |
| robust_down | BP | GO:0046661 | male sex differentiation | 25/1829 | 105/10880 | 0.0405944056865978 | 0.369581223503602 | 0.341394648530399 | GFRA1/NUPR1/ADAM15/HSD17B4/LGR4/DHX37/ATN1/ | 25 | FALSE | FALSE |
| robust_down | BP | GO:0071559 | response to transforming growth factor beta | 48/1829 | 224/10880 | 0.0408310115074359 | 0.371079721865639 | 0.342778862037734 | ZFP36L2/SPRY2/VASN/CD109/SKI/ID1/LRRC32/CREBB | 48 | FALSE | FALSE |
| robust_down | BP | GO:0002292 | T cell differentiation involved in immune response | 16/1829 | 61/10880 | 0.0413413928031132 | 0.375056685060637 | 0.34645251715285 | BRD2/STAT6/MALT1/EP300/RARA/NFKBIZ/ANXA1/BCL3/ | 16 | FALSE | FALSE |
| robust_down | BP | GO:0071560 | cellular response to transforming growth factor beta sti | 47/1829 | 219/10880 | 0.0416427182029809 | 0.377126409314518 | 0.34836439129383 | ZFP36L2/SPRY2/VASN/CD109/SKI/ID1/LRRC32/CREBB | 47 | FALSE | FALSE |
| robust_down | BP | GO:0042100 | B cell proliferation | 13/1829 | 47/10880 | 0.0422263872715318 | 0.381072808424174 | 0.352009813331859 | IRS2/ADA/NFKBIZ/CD320/PRKCD/PKN1/TNFRSF21/TLR4 | 13 | FALSE | FALSE |
| robust_down | BP | GO:1903573 | negative regulation of response to endoplasmic reticulu | 13/1829 | 47/10880 | 0.0422263872715318 | 0.381072808424174 | 0.352009813331859 | RACK1/UBXN1/CREBRF/AKT3/USP25/UBXN2A/NCK1/NC | 13 | FALSE | FALSE |
| robust_down | BP | GO:0009746 | response to hexose | 31/1829 | 136/10880 | 0.0428845826794392 | 0.385799495631675 | 0.356376013818508 | SREBF1/RACK1/IRS2/PIM3/ICAM1/JAGN1/EIF2B5/UNC | 31 | FALSE | FALSE |
| robust_down | BP | GO:0007599 | hemostasis | 37/1829 | 167/10880 | 0.0429752274847861 | 0.385799495631675 | 0.356376013818508 | SERPING1/PROCR/ZNF385A/AXL/THBD/FUNDC2/PDGFR | 37 | FALSE | FALSE |
| robust_down | BP | GO:0051703 | biological process involved in intraspecies interaction | 9/1829 | 29/10880 | 0.0431390852766602 | 0.385799495631675 | 0.356376013818508 | NEGR1/NLGN2/EIF4EBP2/DVL1/MECP2/CLN8/VPS13A/V | 9 | FALSE | FALSE |
| robust_down | BP | GO:0061437 | renal system vasculature development | 9/1829 | 29/10880 | 0.0431390852766602 | 0.385799495631675 | 0.356376013818508 | HES1/TEK/PDGFRB/PDGFRA/GPR4/EGR1/OSR1/PKD2/P | 9 | FALSE | FALSE |
| robust_down | BP | GO:0061440 | kidney vasculature development | 9/1829 | 29/10880 | 0.0431390852766602 | 0.385799495631675 | 0.356376013818508 | HES1/TEK/PDGFRB/PDGFRA/GPR4/EGR1/OSR1/PKD2/P | 9 | FALSE | FALSE |
| robust_down | BP | GO:1904018 | positive regulation of vasculature development | 30/1829 | 131/10880 | 0.0433403562975264 | 0.385799495631675 | 0.356376013818508 | GATA2/KLF4/SASH1/SP1/C3/JUP/ANXA3/TEK/EMP2/FU | 30 | FALSE | FALSE |
| robust_down | BP | GO:0042303 | molting cycle | 18/1829 | 71/10880 | 0.0433851358500239 | 0.385799495631675 | 0.356376013818508 | RELA/EGFR/SOX18/CD109/LAMA5/LGR4/APCDD1/EDA/S | 18 | FALSE | FALSE |
| robust_down | BP | GO:0042633 | hair cycle | 18/1829 | 71/10880 | 0.0433851358500239 | 0.385799495631675 | 0.356376013818508 | RELA/EGFR/SOX18/CD109/LAMA5/LGR4/APCDD1/EDA/S | 18 | FALSE | FALSE |
| robust_down | BP | GO:0010171 | body morphogenesis | 11/1829 | 38/10880 | 0.0436480345533967 | 0.385799495631675 | 0.356376013818508 | MMP2/SKI/EP300/PDGFRA/ANKRD11/MSX1/IFT122/CRI | 11 | FALSE | FALSE |
| robust_down | BP | GO:0140719 | constitutive heterochromatin formation | 11/1829 | 38/10880 | 0.0436480345533967 | 0.385799495631675 | 0.356376013818508 | EHMT1/RIF1/PPM1D/SIRT1/DOT1L/BAZ2A/MBD2/MBD1 | 11 | FALSE | FALSE |
| robust_down | BP | GO:0007596 | blood coagulation | 36/1829 | 162/10880 | 0.0436485748017207 | 0.385799495631675 | 0.356376013818508 | SERPING1/PROCR/AXL/THBD/FUNDC2/PDGFRA/MMRN1 | 36 | FALSE | FALSE |
| robust_down | BP | GO:0060541 | respiratory system development | 36/1829 | 162/10880 | 0.0436485748017207 | 0.385799495631675 | 0.356376013818508 | SREBF1/ASXL1/SPRY2/SKI/ID1/PHF14/HES1/CTSH/EP | 36 | FALSE | FALSE |
| robust_down | BP | GO:0044092 | negative regulation of molecular function | 51/1829 | 241/10880 | 0.0439335819995029 | 0.387653678156573 | 0.358088784790469 | GPRC5A/NUPR1/RACK1/ID1/RIPOR1/SH3BP4/ADAM15/[illegible] | 51 | FALSE | FALSE |
| robust_down | BP | GO:0051091 | positive regulation of DNA-binding transcription factor a | 19/1829 | 76/10880 | 0.0440587279009635 | 0.388093375852419 | 0.358494948390746 | RELA/ANXA3/EP300/RIPK1/RPS6KA5/NPM1/CRTC2/BCL[illegible] | 19 | FALSE | FALSE |
| robust_down | BP | GO:1903844 | regulation of cellular response to transforming growth f | 28/1829 | 121/10880 | 0.044138184398763 | 0.388115885294823 | 0.358515741122329 | SPRY2/VASN/CD109/SKI/LRRC32/CREBBP/EP300/ING1 | 28 | FALSE | FALSE |
| robust_down | BP | GO:0009743 | response to carbohydrate | 35/1829 | 157/10880 | 0.0443129293407984 | 0.388115885294823 | 0.358515741122329 | SREBF1/RACK1/IRS2/PIM3/ICAM1/JAGN1/EIF2B5/UNC | 35 | FALSE | FALSE |
| robust_down | BP | GO:0046847 | filopodium assembly | 14/1829 | 52/10880 | 0.0443439081222559 | 0.388115885294823 | 0.358515741122329 | PALM/ITGB4/S1PR2/DAAM2/PRKCD/ARHGAP44/FMR1/[illegible] | 14 | FALSE | FALSE |
| robust_down | BP | GO:0002040 | sprouting angiogenesis | 27/1829 | 116/10880 | 0.0444671538034813 | 0.388115885294823 | 0.358515741122329 | GATA2/KLF4/TEK/TGFBR3/MMRN2/ANXA1/MMRN1/FU[illegible] | 27 | FALSE | FALSE |
| robust_down | BP | GO:0002286 | T cell activation involved in immune response | 20/1829 | 81/10880 | 0.0445436916059601 | 0.388115885294823 | 0.358515741122329 | BRD2/STAT6/MALT1/ICAM1/EP300/RARA/NFKBIZ/ANXA | 20 | FALSE | FALSE |
| robust_down | BP | GO:0014897 | striated muscle hypertrophy | 20/1829 | 81/10880 | 0.0445436916059601 | 0.388115885294823 | 0.358515741122329 | ACACB/TNFRSF1B/PPP3CA/KLF15/FOXO1/MYH6/LMCD1 | 20 | FALSE | FALSE |
| robust_down | BP | GO:0003158 | endothelium development | 26/1829 | 111/10880 | 0.0447391492072822 | 0.388115885294823 | 0.358515741122329 | SOX18/ID1/ICAM1/PTPRS/SOX17/FOXJ2/S1PR2/FASN | 26 | FALSE | FALSE |
| robust_down | BP | GO:0032640 | tumor necrosis factor production | 26/1829 | 111/10880 | 0.0447391492072822 | 0.388115885294823 | 0.358515741122329 | AXL/AKAP12/RIPK1/ELF4/RARA/BCL3/NFATC4/AKAP8/ | 26 | FALSE | FALSE |
| robust_down | BP | GO:0032680 | regulation of tumor necrosis factor production | 26/1829 | 111/10880 | 0.0447391492072822 | 0.388115885294823 | 0.358515741122329 | AXL/AKAP12/RIPK1/ELF4/RARA/BCL3/NFATC4/AKAP8/ | 26 | FALSE | FALSE |
| robust_down | BP | GO:0045446 | endothelial cell differentiation | 22/1829 | 91/10880 | 0.0450501876874944 | 0.390157339754048 | 0.360401501499955 | SOX18/ID1/ICAM1/PTPRS/SOX17/FOXJ2/S1PR2/FASN/ | 22 | FALSE | FALSE |
| robust_down | BP | GO:0045137 | development of primary sexual characteristics | 33/1829 | 147/10880 | 0.0456034980829798 | 0.393989829822347 | 0.363941701912356 | GFRA1/MMP2/NUPR1/WDR19/ADAM15/HSD17B4/EIF2 | 33 | FALSE | FALSE |
| robust_down | BP | GO:0001649 | osteoblast differentiation | 38/1829 | 173/10880 | 0.0457220877612582 | 0.393989829822347 | 0.363941701912356 | PTH1R/JUND/PTCH1/SKI/ID1/CTNNBIP1/HSD17B4/ATF | 38 | FALSE | FALSE |
| robust_down | BP | GO:0050708 | regulation of protein secretion | 38/1829 | 173/10880 | 0.0457220877612582 | 0.393989829822347 | 0.363941701912356 | SREBF1/IRS1/NLGN2/IRS2/PIM3/DOC2B/JAGN1/RPH3A | 38 | FALSE | FALSE |
| robust_down | BP | GO:0001558 | regulation of cell growth | 63/1829 | 306/10880 | 0.0458131223345735 | 0.394113048629786 | 0.364055523283093 | RACK1/EGFR/PTPRS/SH3BP4/ADAM15/CPNE8/JADE3/J | 63 | FALSE | FALSE |
| robust_down | BP | GO:0090287 | regulation of cellular response to growth factor stimulus | 52/1829 | 247/10880 | 0.0458893516743395 | 0.394113048629786 | 0.364055523283093 | DCN/SPRY2/VASN/CD109/SKI/CYFIP1/LRRC32/HES1/ | 52 | FALSE | FALSE |
| robust_down | BP | GO:0034284 | response to monosaccharide | 32/1829 | 142/10880 | 0.0462231349803541 | 0.395968727721511 | 0.365769676684338 | SREBF1/RACK1/IRS2/PIM3/ICAM1/JAGN1/EIF2B5/UNC | 32 | FALSE | FALSE |
| robust_down | BP | GO:0043065 | positive regulation of apoptotic process | 81/1829 | 404/10880 | 0.0462591061689016 | 0.395968727721511 | 0.365769676684338 | GSN/LTBR/MMP2/NUPR1/RACK1/AIFM2/CALHM2/SP1/[illegible] | 81 | FALSE | FALSE |
| robust_down | BP | GO:0031579 | membrane raft organization | 8/1829 | 25/10880 | 0.0465734640467252 | 0.396682744186405 | 0.366429237789111 | GSN/EMP2/NPC1/ANXA2/RFTN1/LRCH4/MYADM/IQGA[illegible] | 8 | FALSE | FALSE |
| robust_down | BP | GO:0045191 | regulation of isotype switching | 8/1829 | 25/10880 | 0.0465734640467252 | 0.396682744186405 | 0.366429237789111 | STAT6/RIF1/MAD2L2/EXOSC6/IL27RA/TP53BP1/BCL6/S | 8 | FALSE | FALSE |
| robust_down | BP | GO:0048668 | collateral sprouting | 8/1829 | 25/10880 | 0.0465734640467252 | 0.396682744186405 | 0.366429237789111 | PTPRS/DVL1/RGMA/ULK1/IST1/NGF/NPR2/CD2AP | 8 | FALSE | FALSE |
| robust_down | BP | GO:0003197 | endocardial cushion development | 12/1829 | 43/10880 | 0.0468145640926431 | 0.397422485616787 | 0.367112561912654 | ADAMTS5/SNAI1/BMP2/TBX3/TGFBR2/ACVRL1/MSX1/E | 12 | FALSE | FALSE |
| robust_down | BP | GO:0099024 | plasma membrane invagination | 12/1829 | 43/10880 | 0.0468145640926431 | 0.397422485616787 | 0.367112561912654 | GSN/GATA2/C3/GULP1/MARCO/RAC1/ELMO1/ABCA1/S | 12 | FALSE | FALSE |
| robust_down | BP | GO:0071695 | anatomical structure maturation | 36/1829 | 163/10880 | 0.0472763678777324 | 0.399682379386784 | 0.369200102053384 | GATA2/PTH1R/MMP2/KDM1A/SOX18/AXL/LHX6/PLXNB | 36 | FALSE | FALSE |
| robust_down | BP | GO:0072163 | mesonephric epithelium development | 16/1829 | 62/10880 | 0.0473422014708255 | 0.399682379386784 | 0.369200102053384 | PTCH1/CTNNBIP1/HES1/PBX1/LAMA5/LGR4/BMP2/RAR | 16 | FALSE | FALSE |
| robust_down | BP | GO:0072164 | mesonephric tubule development | 16/1829 | 62/10880 | 0.0473422014708255 | 0.399682379386784 | 0.369200102053384 | PTCH1/CTNNBIP1/HES1/PBX1/LAMA5/LGR4/BMP2/RAR | 16 | FALSE | FALSE |
| robust_down | BP | GO:0030073 | insulin secretion | 30/1829 | 132/10880 | 0.047391021503071 | 0.399682379386784 | 0.369200102053384 | SREBF1/IRS1/NLGN2/IRS2/PIM3/DOC2B/JAGN1/RPH3AL | 30 | FALSE | FALSE |
| robust_down | BP | GO:0002791 | regulation of peptide secretion | 29/1829 | 127/10880 | 0.0479294458408292 | 0.402904460714181 | 0.372176447312149 | SREBF1/IRS1/NLGN2/IRS2/PIM3/DOC2B/JAGN1/RPH3AL | 29 | FALSE | FALSE |
| robust_down | BP | GO:0045766 | positive regulation of angiogenesis | 29/1829 | 127/10880 | 0.0479294458408292 | 0.402904460714181 | 0.372176447312149 | GATA2/KLF4/SASH1/SP1/C3/JUP/ANXA3/TEK/EMP2/FU | 29 | FALSE | FALSE |
| robust_down | BP | GO:0010762 | regulation of fibroblast migration | 10/1829 | 34/10880 | 0.0480448594787649 | 0.403216874420318 | 0.372465034395637 | AKAP12/MTA2/RAC1/HYAL2/ARHGAP4/GNA13/GNA12/ | 10 | FALSE | FALSE |
| robust_down | BP | GO:0016311 | dephosphorylation | 27/1829 | 117/10880 | 0.0488850099842895 | 0.407583464598216 | 0.376498601103728 | CTDSP2/TNS2/PTPN13/PTPRS/SGPP2/BMP2/PPP3CA/D | 27 | FALSE | FALSE |
| robust_down | BP | GO:0043010 | camera-type eye development | 49/1829 | 232/10880 | 0.0489222711675018 | 0.407583464598216 | 0.376498601103728 | KLF4/TTLL5/SPRY2/EGFR/WDR19/SKI/HES1/ATF4/PDG | 49 | FALSE | FALSE |
| robust_down | BP | GO:0016601 | Rac protein signal transduction | 13/1829 | 48/10880 | 0.0493223457941695 | 0.407583464598216 | 0.376498601103728 | WASF2/EPS8/CYFIP1/TEK/RAC1/ARHGAP44/RHOU/FAR | 13 | FALSE | FALSE |
| robust_down | BP | GO:0021885 | forebrain cell migration | 13/1829 | 48/10880 | 0.0493223457941695 | 0.407583464598216 | 0.376498601103728 | EGFR/AXL/LHX6/ZMIZ1/RAC1/SUN2/PSEN1/LAMB1/OG | 13 | FALSE | FALSE |
| robust_down | BP | GO:0006672 | ceramide metabolic process | 19/1829 | 77/10880 | 0.0496151375641366 | 0.407583464598216 | 0.376498601103728 | SMPD4/ST6GALNAC3/CERS2/ACER3/GLA/PLPP3/B4GAL | 19 | FALSE | FALSE |
| robust_down | BP | GO:0032355 | response to estradiol | 19/1829 | 77/10880 | 0.0496151375641366 | 0.407583464598216 | 0.376498601103728 | MMP2/EGFR/PTCH1/AREG/RARA/NCOA3/DUSP1/NCOA | 19 | FALSE | FALSE |

| set | ONTOLOGY | ID | Description | GeneRatio | BgRatio | pvalue | p.adjust | qvalue | geneID | Count | contains_NPPA | contains_NPPB |
|---|---|---|---|---|---|---|---|---|---|---|---|---|
| robust_down | BP | GO:0042476 | odontogenesis | 19/1829 | 77/10880 | 0.0496151375641366 | 0.407583464598216 | 0.376498601103728 | LAMA5/CSF1/APCDD1/EDA/PDGFRA/BMP2/ANKRD11/M | 19 | FALSE | FALSE |
| robust_down | BP | GO:0098773 | skin epidermis development | 19/1829 | 77/10880 | 0.0496151375641366 | 0.407583464598216 | 0.376498601103728 | KLF4/RELA/EGFR/SOX18/CD109/LAMA5/LGR4/APCDD1/ | 19 | FALSE | FALSE |
| robust_down | BP | GO:0006760 | folic acid-containing compound metabolic process | 7/1829 | 21/10880 | 0.0497339033684151 | 0.407583464598216 | 0.376498601103728 | ATIC/SHMT1/GGH/MTHFR/SLC25A32/MTHFD1/FPGS | 7 | FALSE | FALSE |
| robust_down | BP | GO:0034383 | low-density lipoprotein particle clearance | 7/1829 | 21/10880 | 0.0497339033684151 | 0.407583464598216 | 0.376498601103728 | APOB/SOAT1/ANXA2/MYLIP/LDLR/HNRNPK/CD36 | 7 | FALSE | FALSE |
| robust_down | BP | GO:0097484 | dendrite extension | 7/1829 | 21/10880 | 0.0497339033684151 | 0.407583464598216 | 0.376498601103728 | CYFIP1/CPNE8/ITSN2/CYFIP2/SLC9A6/RNF157/SPAG9 | 7 | FALSE | FALSE |
| robust_down | BP | GO:1900102 | negative regulation of endoplasmic reticulum unfolded | 7/1829 | 21/10880 | 0.0497339033684151 | 0.407583464598216 | 0.376498601103728 | RACK1/CREBRF/AKT3/NCK1/NCK2/XBP1/ATAD3A | 7 | FALSE | FALSE |
| robust_down | BP | GO:1903829 | positive regulation of protein localization | 69/1829 | 340/10880 | 0.0497982165896053 | 0.407583464598216 | 0.376498601103728 | GPSM2/RACK1/EGFR/NLGN2/IRS2/RIPOR1/CREBBP/JUP | 69 | FALSE | FALSE |
| robust_down | BP | GO:0030833 | regulation of actin filament polymerization | 24/1829 | 102/10880 | 0.0498940915894982 | 0.407583464598216 | 0.376498601103728 | GSN/EPS8/CDC42EP2/CYFIP1/BAIAP2/RAC1/TMOD3/DA | 24 | FALSE | FALSE |
| robust_down | BP | GO:1905039 | carboxylic acid transmembrane transport | 24/1829 | 102/10880 | 0.0498940915894982 | 0.407583464598216 | 0.376498601103728 | IRS2/SLC5A6/ACACB/ACSL1/SLC1A5/SLC7A6/SLC25A13 | 24 | FALSE | FALSE |
| robust_down | BP | GO:0014896 | muscle hypertrophy | 20/1829 | 82/10880 | 0.0499486286484766 | 0.407583464598216 | 0.376498601103728 | ACACB/TNFRSF1B/PPP3CA/KLF15/FOXO1/MYH6/LMCD1 | 20 | FALSE | FALSE |
| robust_down | BP | GO:0061041 | regulation of wound healing | 20/1829 | 82/10880 | 0.0499486286484766 | 0.407583464598216 | 0.376498601103728 | SERPING1/CD109/THBD/PDGFRA/ANXA1/MMRN1/CASK | 20 | FALSE | FALSE |
| robust_down | BP | GO:0007269 | neurotransmitter secretion | 23/1829 | 97/10880 | 0.050075552875098 | 0.407583464598216 | 0.376498601103728 | CADPS2/DOC2B/RPH3AL/UNC13B/NAPA/DVL1/SYN2/PP | 23 | FALSE | FALSE |
| robust_down | BP | GO:0099643 | signal release from synapse | 23/1829 | 97/10880 | 0.050075552875098 | 0.407583464598216 | 0.376498601103728 | CADPS2/DOC2B/RPH3AL/UNC13B/NAPA/DVL1/SYN2/PP | 23 | FALSE | FALSE |
| robust_down | BP | GO:0150063 | visual system development | 56/1829 | 270/10880 | 0.0506049204323084 | 0.407583464598216 | 0.376498601103728 | KLF4/CPAMD8/TTLL5/SPRY2/EGFR/WDR19/SKI/MYO7A/ | 56 | FALSE | FALSE |
| robust_down | BP | GO:0042886 | amide transport | 44/1829 | 206/10880 | 0.0507790315619459 | 0.407583464598216 | 0.376498601103728 | SREBF1/IRS1/NLGN2/IRS2/PLTP/PIM3/SLC5A6/DOC2B/ | 44 | FALSE | FALSE |
| robust_down | BP | GO:0042063 | gliogenesis | 53/1829 | 254/10880 | 0.050916478919249 | 0.407583464598216 | 0.376498601103728 | NEGR1/RELA/SKI/HES1/LPAR1/CSF1/TPPP/TNFRSF1B/ | 53 | FALSE | FALSE |
| robust_down | BP | GO:0051701 | biological process involved in interaction with host | 31/1829 | 138/10880 | 0.0510165246850501 | 0.407583464598216 | 0.376498601103728 | EGFR/AXL/ILF3/ICAM1/SLC1A5/NPC1/AGTR1/CD55/EP | 31 | FALSE | FALSE |
| robust_down | BP | GO:0002042 | cell migration involved in sprouting angiogenesis | 14/1829 | 53/10880 | 0.0512851354421459 | 0.407583464598216 | 0.376498601103728 | GATA2/KLF4/TGFBR3/MMRN2/ANXA1/MMRN1/EPHB4/ | 14 | FALSE | FALSE |
| robust_down | BP | GO:0006695 | cholesterol biosynthetic process | 14/1829 | 53/10880 | 0.0512851354421459 | 0.407583464598216 | 0.376498601103728 | SREBF1/GPR146/LSS/APOB/DHCR7/NSDHL/MBTPS1/EBP | 14 | FALSE | FALSE |
| robust_down | BP | GO:0045600 | positive regulation of fat cell differentiation | 14/1829 | 53/10880 | 0.0512851354421459 | 0.407583464598216 | 0.376498601103728 | ZNF385A/BMP2/ZC3H12A/ZFP36/PPARG/HNRNPU/MED | 14 | FALSE | FALSE |
| robust_down | BP | GO:1902653 | secondary alcohol biosynthetic process | 14/1829 | 53/10880 | 0.0512851354421459 | 0.407583464598216 | 0.376498601103728 | SREBF1/GPR146/LSS/APOB/DHCR7/NSDHL/MBTPS1/EBP | 14 | FALSE | FALSE |
| robust_down | BP | GO:0042551 | neuron maturation | 11/1829 | 39/10880 | 0.0518954296407181 | 0.407583464598216 | 0.376498601103728 | GATA2/KDM1A/C3/MTCH1/KCNIP2/RAC1/MECP2/NGF/ | 11 | FALSE | FALSE |
| robust_down | BP | GO:0042771 | intrinsic apoptotic signaling pathway in response to DN | 11/1829 | 39/10880 | 0.0518954296407181 | 0.407583464598216 | 0.376498601103728 | ZNF385A/NUPR1/KDM1A/EP300/BCL3/TOPORS/BAG6/S | 11 | FALSE | FALSE |
| robust_down | BP | GO:0061028 | establishment of endothelial barrier | 11/1829 | 39/10880 | 0.0518954296407181 | 0.407583464598216 | 0.376498601103728 | SOX18/ICAM1/PTPRS/S1PR2/FASN/EZR/RAP1B/RAPGE | 11 | FALSE | FALSE |
| robust_down | BP | GO:0099504 | synaptic vesicle cycle | 35/1829 | 159/10880 | 0.0520078694416957 | 0.407583464598216 | 0.376498601103728 | CADPS2/NLGN2/ATP6V0A1/AP2A2/LPAR1/DOC2B/RPH3 | 35 | FALSE | FALSE |
| robust_down | BP | GO:0002089 | lens morphogenesis in camera-type eye | 6/1829 | 17/10880 | 0.052122957728934 | 0.407583464598216 | 0.376498601103728 | SKI/ATF4/EPHA2/NECTIN1/TBC1D20/NECTIN3 | 6 | FALSE | FALSE |
| robust_down | BP | GO:0002825 | regulation of T-helper 1 type immune response | 6/1829 | 17/10880 | 0.052122957728934 | 0.407583464598216 | 0.376498601103728 | ANXA1/IL1R1/IL18R1/IL27RA/IL1RL1/ZDHHC9 | 6 | FALSE | FALSE |
| robust_down | BP | GO:0006670 | sphingosine metabolic process | 6/1829 | 17/10880 | 0.052122957728934 | 0.407583464598216 | 0.376498601103728 | SGPP2/ACER3/PLPP3/ACER2/SGPP1/SPTLC1 | 6 | FALSE | FALSE |
| robust_down | BP | GO:0032288 | myelin assembly | 6/1829 | 17/10880 | 0.052122957728934 | 0.407583464598216 | 0.376498601103728 | PMP22/PLLP/TPPP/ITGB4/EPB41L3/CD9 | 6 | FALSE | FALSE |
| robust_down | BP | GO:0035136 | forelimb morphogenesis | 6/1829 | 17/10880 | 0.052122957728934 | 0.407583464598216 | 0.376498601103728 | TBX3/MSX1/IFT122/OSR1/VPS54/RDH10 | 6 | FALSE | FALSE |
| robust_down | BP | GO:0035335 | peptidyl-tyrosine dephosphorylation | 6/1829 | 17/10880 | 0.052122957728934 | 0.407583464598216 | 0.376498601103728 | TNS2/PTPN13/PTPRS/DUSP1/PTPN12/EPM2A | 6 | FALSE | FALSE |
| robust_down | BP | GO:0006979 | response to oxidative stress | 67/1829 | 330/10880 | 0.0521698538151474 | 0.407583464598216 | 0.376498601103728 | KLF4/MMP2/RELA/RACK1/AIFM2/FBLN5/SP1/OXR1/WR | 67 | FALSE | FALSE |
| robust_down | BP | GO:0001765 | membrane raft assembly | 5/1829 | 13/10880 | 0.0527273234016058 | 0.407583464598216 | 0.376498601103728 | EMP2/ANXA2/RFTN1/LRCH4/IQGAP1 | 5 | FALSE | FALSE |
| robust_down | BP | GO:0010984 | regulation of lipoprotein particle clearance | 5/1829 | 13/10880 | 0.0527273234016058 | 0.407583464598216 | 0.376498601103728 | ANXA2/MYLIP/LDLR/HNRNPK/GPIHBP1 | 5 | FALSE | FALSE |
| robust_down | BP | GO:0014004 | microglia differentiation | 5/1829 | 13/10880 | 0.0527273234016058 | 0.407583464598216 | 0.376498601103728 | NAGLU/VPS13A/TLR4/VPS54/QKI | 5 | FALSE | FALSE |
| robust_down | BP | GO:0021983 | pituitary gland development | 5/1829 | 13/10880 | 0.0527273234016058 | 0.407583464598216 | 0.376498601103728 | GATA2/HES1/BMP2/MSX1/RBPJ | 5 | FALSE | FALSE |
| robust_down | BP | GO:0043032 | positive regulation of macrophage activation | 5/1829 | 13/10880 | 0.0527273234016058 | 0.407583464598216 | 0.376498601103728 | JUND/TNIP2/CTSC/IL1RL1/TLR4 | 5 | FALSE | FALSE |
| robust_down | BP | GO:0070207 | protein homotrimerization | 5/1829 | 13/10880 | 0.0527273234016058 | 0.407583464598216 | 0.376498601103728 | SCARA5/STEAP4/SLC1A5/SIGMAR1/ALOX5AP | 5 | FALSE | FALSE |
| robust_down | BP | GO:0072243 | metanephric nephron epithelium development | 5/1829 | 13/10880 | 0.0527273234016058 | 0.407583464598216 | 0.376498601103728 | HES1/LGR4/OSR1/PKD2/PKD1 | 5 | FALSE | FALSE |
| robust_down | BP | GO:0072520 | seminiferous tubule development | 5/1829 | 13/10880 | 0.0527273234016058 | 0.407583464598216 | 0.376498601103728 | SCAPER/SPATA2/TBC1D20/SMAD4/ADGRG1 | 5 | FALSE | FALSE |
| robust_down | BP | GO:0098877 | neurotransmitter receptor transport to plasma membra | 5/1829 | 13/10880 | 0.0527273234016058 | 0.407583464598216 | 0.376498601103728 | ARHGAP44/SLC1A1/RAB8A/RAB11A/STX3 | 5 | FALSE | FALSE |
| robust_down | BP | GO:2000677 | regulation of transcription regulatory region DNA bindin | 5/1829 | 13/10880 | 0.0527273234016058 | 0.407583464598216 | 0.376498601103728 | ZNF593/DOT1L/RNF220/PSEN1/NSD1 | 5 | FALSE | FALSE |
| robust_down | BP | GO:2001185 | regulation of CD8-positive, alpha-beta T cell activation | 5/1829 | 13/10880 | 0.0527273234016058 | 0.407583464598216 | 0.376498601103728 | VSIR/SLC4A2/SH3RF1/NCKAP1L/ZBTB7B | 5 | FALSE | FALSE |
| robust_down | BP | GO:0001937 | negative regulation of endothelial cell proliferation | 9/1829 | 30/10880 | 0.0527572619613837 | 0.407583464598216 | 0.376498601103728 | MMRN2/ACVRL1/ENG/PPARG/ATOH8/CCL2/RGCC/TGFB | 9 | FALSE | FALSE |
| robust_down | BP | GO:0030224 | monocyte differentiation | 9/1829 | 30/10880 | 0.0527572619613837 | 0.407583464598216 | 0.376498601103728 | CTNNBIP1/RXRA/CSF1/PDE1B/FASN/PIR/THOC5/PPARG/ | 9 | FALSE | FALSE |
| robust_down | BP | GO:0045601 | regulation of endothelial cell differentiation | 9/1829 | 30/10880 | 0.0527572619613837 | 0.407583464598216 | 0.376498601103728 | FOXJ2/S1PR2/ACVRL1/DSG2/VEZF1/ATOH8/APOLD1/AD | 9 | FALSE | FALSE |
| robust_down | BP | GO:0060563 | neuroepithelial cell differentiation | 9/1829 | 30/10880 | 0.0527572619613837 | 0.407583464598216 | 0.376498601103728 | GATA2/HES1/BMP2/MSX1/DLG5/FAM20C/CEBPB/NFE2L | 9 | FALSE | FALSE |
| robust_down | BP | GO:0019058 | viral life cycle | 48/1829 | 228/10880 | 0.0533352575579162 | 0.411432009275363 | 0.380053631700122 | NMT2/EGFR/AXL/ILF3/ICAM1/SLC1A5/NPC1/AGTR1/CD | 48 | FALSE | FALSE |
| robust_down | BP | GO:0001823 | mesonephros development | 16/1829 | 63/10880 | 0.0539315177153637 | 0.414789717592939 | 0.383155260186763 | PTCH1/CTNNBIP1/HES1/PBX1/LAMA5/LGR4/BMP2/RAR | 16 | FALSE | FALSE |
| robust_down | BP | GO:0060395 | SMAD protein signal transduction | 16/1829 | 63/10880 | 0.0539315177153637 | 0.414789717592939 | 0.383155260186763 | SKI/TGFBR3/BMP2/ZMIZ1/TGFBR2/ACVRL1/FOS/SMAD | 16 | FALSE | FALSE |
| robust_down | BP | GO:0050657 | nucleic acid transport | 32/1829 | 144/10880 | 0.0546286266897146 | 0.417498573553914 | 0.385657521854576 | POM121/AHCTF1/NUP205/NUP214/HNRNPA2B1/TGFBR | 32 | FALSE | FALSE |
| robust_down | BP | GO:0050658 | RNA transport | 32/1829 | 144/10880 | 0.0546286266897146 | 0.417498573553914 | 0.385657521854576 | POM121/AHCTF1/NUP205/NUP214/HNRNPA2B1/TGFBR | 32 | FALSE | FALSE |
| robust_down | BP | GO:1905477 | positive regulation of protein localization to membrane | 17/1829 | 68/10880 | 0.0547533976912545 | 0.417498573553914 | 0.385657521854576 | RACK1/EGFR/NLGN2/CNST/WNK3/RAC1/EPHA2/EZR/PD | 17 | FALSE | FALSE |
| robust_down | BP | GO:0030521 | androgen receptor signaling pathway | 12/1829 | 44/10880 | 0.0548921615633489 | 0.417498573553914 | 0.385657521854576 | KDM1A/EP300/ZMIZ1/RWDD1/SIRT1/PKN1/NCOR2/DA | 12 | FALSE | FALSE |
| robust_down | BP | GO:0071364 | cellular response to epidermal growth factor stimulus | 12/1829 | 44/10880 | 0.0548921615633489 | 0.417498573553914 | 0.385657521854576 | ZFP36L2/EGFR/BAIAP2/FOS/PTPN12/ZFP36/ERRFI1/PDP | 12 | FALSE | FALSE |
| robust_down | BP | GO:2000351 | regulation of endothelial cell apoptotic process | 12/1829 | 44/10880 | 0.0548921615633489 | 0.417498573553914 | 0.385657521854576 | GATA2/ID1/ICAM1/TEK/TNIP2/FUT1/PDPK1/FOXO3/XBP | 12 | FALSE | FALSE |
| robust_down | BP | GO:0001952 | regulation of cell-matrix adhesion | 24/1829 | 103/10880 | 0.0550753506179825 | 0.417498573553914 | 0.385657521854576 | JUP/ADAM15/TEK/CSF1/ARHGAP6/EMP2/APOD/RAC1/C | 24 | FALSE | FALSE |
| robust_down | BP | GO:1903825 | organic acid transmembrane transport | 24/1829 | 103/10880 | 0.0550753506179825 | 0.417498573553914 | 0.385657521854576 | IRS2/SLC5A6/ACACB/ACSL1/SLC1A5/SLC7A6/SLC25A13 | 24 | FALSE | FALSE |
| robust_down | BP | GO:0002824 | positive regulation of adaptive immune response based | 18/1829 | 73/10880 | 0.0553128003791645 | 0.417498573553914 | 0.385657521854576 | BRD2/STAT6/MALT1/C3/EP300/ADA/NFKBIZ/CD55/RIF1 | 18 | FALSE | FALSE |
| robust_down | BP | GO:0042471 | ear morphogenesis | 18/1829 | 73/10880 | 0.0553128003791645 | 0.417498573553914 | 0.385657521854576 | GATA2/SPRY2/WDR19/MYO7A/DVL1/TBX3/RAC1/MAFB | 18 | FALSE | FALSE |
| robust_down | BP | GO:0010927 | cellular component assembly involved in morphogenesis | 23/1829 | 98/10880 | 0.0554180136446492 | 0.417498573553914 | 0.385657521854576 | PMP22/PLLP/TPPP/PDGFRB/PDGFRA/TMOD3/CSRP2/ITG | 23 | FALSE | FALSE |
| robust_down | BP | GO:0031507 | heterochromatin formation | 23/1829 | 98/10880 | 0.0554180136446492 | 0.417498573553914 | 0.385657521854576 | EHMT1/RIF1/PPM1D/SIRT1/DOT1L/CDK2/MECP2/HNR | 23 | FALSE | FALSE |

| set | ONTOLOGY | ID | Description | GeneRatio | BgRatio | pvalue | p.adjust | qvalue | geneID | Count | contains_NPPA | contains_NPPB |
|---|---|---|---|---|---|---|---|---|---|---|---|---|
| robust_down | BP | GO:0032989 | cellular anatomical entity morphogenesis | 23/1829 | 98/10880 | 0.0554180136446492 | 0.417498573553914 | 0.385657521854576 | PMP22/PLLP/TPPP/PDGFRB/PDGFRA/TMOD3/CSRP2/ITC | 23 | FALSE | FALSE |
| robust_down | BP | GO:0072073 | kidney epithelium development | 23/1829 | 98/10880 | 0.0554180136446492 | 0.417498573553914 | 0.385657521854576 | ASXL1/PTCH1/CTNNBIP1/HES1/PBX1/LAMA5/LGR4/BM | 23 | FALSE | FALSE |
| robust_down | BP | GO:0032456 | endocytic recycling | 19/1829 | 78/10880 | 0.0556517485365603 | 0.41864738716627 | 0.386718719757704 | SNX30/DENND1A/PTPN23/ANKRD27/HGS/ARHGAP44/E | 19 | FALSE | FALSE |
| robust_down | BP | GO:0035821 | modulation of process of another organism | 21/1829 | 88/10880 | 0.0558016674911339 | 0.419163254492438 | 0.387195243816031 | GSN/SP1/EP300/TAF11/IGF2R/YTHDC2/FASN/ZC3H12A | 21 | FALSE | FALSE |
| robust_down | BP | GO:0048880 | sensory system development | 56/1829 | 272/10880 | 0.0569434480999492 | 0.424828006205672 | 0.3924279661438 | KLF4/CPAMD8/TTLL5/SPRY2/EGFR/WDR19/SKI/MYO7A/ | 56 | FALSE | FALSE |
| robust_down | BP | GO:0090087 | regulation of peptide transport | 29/1829 | 129/10880 | 0.0571282059157994 | 0.424828006205672 | 0.3924279661438 | SREBF1/IRS1/NLGN2/IRS2/PIM3/DOC2B/JAGN1/RPH3AL | 29 | FALSE | FALSE |
| robust_down | BP | GO:0060390 | regulation of SMAD protein signal transduction | 13/1829 | 49/10880 | 0.0571974272860575 | 0.424828006205672 | 0.3924279661438 | SKI/TGFBR3/BMP2/TGFBR2/ACVRL1/SMAD3/ENG/PPAR | 13 | FALSE | FALSE |
| robust_down | BP | GO:0072577 | endothelial cell apoptotic process | 13/1829 | 49/10880 | 0.0571974272860575 | 0.424828006205672 | 0.3924279661438 | GATA2/ID1/ICAM1/TEK/TNIP2/FUT1/MAP3K5/PDPK1/F | 13 | FALSE | FALSE |
| robust_down | BP | GO:0030162 | regulation of proteolysis | 63/1829 | 310/10880 | 0.0572759683085315 | 0.424828006205672 | 0.3924279661438 | GSN/GAS1/TIMP3/NUPR1/RACK1/KEAP1/TNFRSF1B/CST | 63 | FALSE | FALSE |
| robust_down | BP | GO:0032924 | activin receptor signaling pathway | 10/1829 | 35/10880 | 0.0575063525987584 | 0.424828006205672 | 0.3924279661438 | SKI/TGFBR2/ACVRL1/LEMD3/SMAD3/ACVR1B/TGIF1/S | 10 | FALSE | FALSE |
| robust_down | BP | GO:0043616 | keratinocyte proliferation | 10/1829 | 35/10880 | 0.0575063525987584 | 0.424828006205672 | 0.3924279661438 | PTCH1/CD109/AREG/NFKBIZ/CASK/ZFP36/STXBP4/PRK | 10 | FALSE | FALSE |
| robust_down | BP | GO:0008340 | determination of adult lifespan | 8/1829 | 26/10880 | 0.057709995021147 | 0.424828006205672 | 0.3924279661438 | WRN/MSH6/ATN1/KCNJ11/NAGLU/LARGE1/KCNJ8/SUV | 8 | FALSE | FALSE |
| robust_down | BP | GO:0030890 | positive regulation of B cell proliferation | 8/1829 | 26/10880 | 0.057709995021147 | 0.424828006205672 | 0.3924279661438 | IRS2/ADA/CD320/TLR4/BCL6/NCKAP1L/TICAM1/CD38 | 8 | FALSE | FALSE |
| robust_down | BP | GO:0032373 | positive regulation of sterol transport | 8/1829 | 26/10880 | 0.057709995021147 | 0.424828006205672 | 0.3924279661438 | PTCH1/PLTP/RXRA/ANXA2/SIRT1/ABCA1/PPARG/ABCG1 | 8 | FALSE | FALSE |
| robust_down | BP | GO:0032376 | positive regulation of cholesterol transport | 8/1829 | 26/10880 | 0.057709995021147 | 0.424828006205672 | 0.3924279661438 | PTCH1/PLTP/RXRA/ANXA2/SIRT1/ABCA1/PPARG/ABCG1 | 8 | FALSE | FALSE |
| robust_down | BP | GO:0072337 | modified amino acid transport | 8/1829 | 26/10880 | 0.057709995021147 | 0.424828006205672 | 0.3924279661438 | SLC5A6/MGST1/SLC7A6/SLC25A20/FOLR2/SLC25A32/AB | 8 | FALSE | FALSE |
| robust_down | BP | GO:0090279 | regulation of calcium ion import | 8/1829 | 26/10880 | 0.057709995021147 | 0.424828006205672 | 0.3924279661438 | HES1/PDGFRB/WNK3/PPP3CA/CASK/PKD2/PDGFB/CCL2 | 8 | FALSE | FALSE |
| robust_down | BP | GO:0097205 | renal filtration | 8/1829 | 26/10880 | 0.057709995021147 | 0.424828006205672 | 0.3924279661438 | CORO2B/PPP3CA/EMP2/TBC1D8B/ADGRF5/PDGFB/MYC | 8 | FALSE | FALSE |
| robust_down | BP | GO:0090092 | regulation of transmembrane receptor protein serine/th | 44/1829 | 208/10880 | 0.0581330901663025 | 0.42733211644359 | 0.394741097277603 | SPRY2/VASN/CD109/SKI/LRRC32/HES1/CREBBP/EP30 | 44 | FALSE | FALSE |
| robust_down | BP | GO:0001654 | eye development | 55/1829 | 267/10880 | 0.0582679017808059 | 0.427712959938024 | 0.395092895265863 | KLF4/CPAMD8/TTLL5/SPRY2/EGFR/WDR19/SKI/MYO7A/ | 55 | FALSE | FALSE |
| robust_down | BP | GO:0001885 | endothelial cell development | 14/1829 | 54/10880 | 0.0589404879224334 | 0.429590288916972 | 0.396827047398562 | SOX18/ID1/ICAM1/PTPRS/S1PR2/FASN/EZR/VEZF1/RA | 14 | FALSE | FALSE |
| robust_down | BP | GO:0002200 | somatic diversification of immune receptors | 14/1829 | 54/10880 | 0.0589404879224334 | 0.429590288916972 | 0.396827047398562 | STAT6/MSH6/NFKBIZ/RIF1/CTNNBL1/MAD2L2/EXOSC6/ | 14 | FALSE | FALSE |
| robust_down | BP | GO:0003143 | embryonic heart tube morphogenesis | 14/1829 | 54/10880 | 0.0589404879224334 | 0.429590288916972 | 0.396827047398562 | SOX18/HES1/SOX17/DVL1/TBX3/TGFBR2/SMAD3/BBS7/ | 14 | FALSE | FALSE |
| robust_down | BP | GO:0048008 | platelet-derived growth factor receptor signaling pathw | 14/1829 | 54/10880 | 0.0589404879224334 | 0.429590288916972 | 0.396827047398562 | PHF14/PDGFRB/PDGFRA/APOD/HGS/STON1/PTPN12/ZF | 14 | FALSE | FALSE |
| robust_down | BP | GO:2000379 | positive regulation of reactive oxygen species metabolic | 14/1829 | 54/10880 | 0.0589404879224334 | 0.429590288916972 | 0.396827047398562 | PID1/AKR1C1/RIPK1/PDGFRB/AGTR1/TGFBR2/PRKCD/Z | 14 | FALSE | FALSE |
| robust_down | BP | GO:0048167 | regulation of synaptic plasticity | 32/1829 | 145/10880 | 0.0592242740983309 | 0.431048989306072 | 0.398174498175219 | CALHM2/EIF4EBP2/ATF4/BAIAP2/DBN1/RARA/RAC1/NF | 32 | FALSE | FALSE |
| robust_down | BP | GO:0072593 | reactive oxygen species metabolic process | 36/1829 | 166/10880 | 0.0594992934129933 | 0.432439857485408 | 0.399459290050561 | PID1/FBLN5/BIRC2/AKR1C1/RIPK1/PDGFRB/RFK/TPO/ | 36 | FALSE | FALSE |
| robust_down | BP | GO:0007423 | sensory organ development | 74/1829 | 371/10880 | 0.0601873002813703 | 0.435837818974222 | 0.402598101749912 | GATA2/KLF4/CPAMD8/TTLL5/SPRY2/EGFR/WDR19/SKI/ | 74 | FALSE | FALSE |
| robust_down | BP | GO:0001837 | epithelial to mesenchymal transition | 31/1829 | 140/10880 | 0.0602205563962053 | 0.435837818974222 | 0.402598101749912 | SPRY2/VASN/KDM1A/ADAM15/TGFBR3/SNAI1/BMP2/EI | 31 | FALSE | FALSE |
| robust_down | BP | GO:0098876 | vesicle-mediated transport to the plasma membrane | 31/1829 | 140/10880 | 0.0602205563962053 | 0.435837818974222 | 0.402598101749912 | SNX30/RACK1/CNST/LPAR1/DENND1A/PTPN23/ANKRD2 | 31 | FALSE | FALSE |
| robust_down | BP | GO:0016197 | endosomal transport | 53/1829 | 257/10880 | 0.0610130651642128 | 0.438653848568553 | 0.40519936331968 | SNX30/DCLK1/TOM1/STX5/RBSN/TMEM87A/DENND1A/ | 53 | FALSE | FALSE |
| robust_down | BP | GO:0045022 | early endosome to late endosome transport | 11/1829 | 40/10880 | 0.0611267754862889 | 0.438653848568553 | 0.40519936331968 | PTPN23/WDR81/STX8/ANKRD27/EMP2/SNX16/PIK3R4/A | 11 | FALSE | FALSE |
| robust_down | BP | GO:0072599 | establishment of protein localization to endoplasmic ret | 11/1829 | 40/10880 | 0.0611267754862889 | 0.438653848568553 | 0.40519936331968 | MAN1A1/SEC63/UBL4A/BAG6/SRPRB/SRP19/VPS54/SRF | 11 | FALSE | FALSE |
| robust_down | BP | GO:0090181 | regulation of cholesterol metabolic process | 11/1829 | 40/10880 | 0.0611267754862889 | 0.438653848568553 | 0.40519936331968 | SREBF1/GPR146/APOB/ACADVL/AGTR1/LDLR/MBTPS1/ | 11 | FALSE | FALSE |
| robust_down | BP | GO:0022404 | molting cycle process | 16/1829 | 64/10880 | 0.0611304538389553 | 0.438653848568553 | 0.40519936331968 | RELA/EGFR/SOX18/CD109/LAMA5/LGR4/APCDD1/EDA/ | 16 | FALSE | FALSE |
| robust_down | BP | GO:0022405 | hair cycle process | 16/1829 | 64/10880 | 0.0611304538389553 | 0.438653848568553 | 0.40519936331968 | RELA/EGFR/SOX18/CD109/LAMA5/LGR4/APCDD1/EDA/ | 16 | FALSE | FALSE |
| robust_down | BP | GO:1901991 | negative regulation of mitotic cell cycle phase transition | 30/1829 | 135/10880 | 0.061205534081271 | 0.438653848568553 | 0.40519936331968 | CTDSP2/KLF4/ZFP36L2/ZW10/RBBP8/FOXO4/STK35/CD | 30 | FALSE | FALSE |
| robust_down | BP | GO:0016055 | Wnt signaling pathway | 71/1829 | 355/10880 | 0.0615029147962043 | 0.439931946757714 | 0.406379985749411 | TMEM88/TLE2/KLF4/GRK5/RACK1/EGFR/SKI/CTNNBIP | 71 | FALSE | FALSE |
| robust_down | BP | GO:1903531 | negative regulation of secretion by cell | 22/1829 | 94/10880 | 0.0615894988962349 | 0.439931946757714 | 0.406379985749411 | SREBF1/IRS1/PIM3/JAGN1/TNFRSF1B/NEO1/ANXA1/FO | 22 | FALSE | FALSE |
| robust_down | BP | GO:0015914 | phospholipid transport | 17/1829 | 69/10880 | 0.0617253633816858 | 0.439931946757714 | 0.406379985749411 | PLTP/PITPNC1/ATP11C/TMEM63B/ATP10A/ETNPPL/LDL | 17 | FALSE | FALSE |
| robust_down | BP | GO:0043112 | receptor metabolic process | 17/1829 | 69/10880 | 0.0617253633816858 | 0.439931946757714 | 0.406379985749411 | SNX16/ANXA2/PIK3R4/MYLIP/LDLR/FURIN/ZNRF3/RNF4 | 17 | FALSE | FALSE |
| robust_down | BP | GO:0030316 | osteoclast differentiation | 18/1829 | 74/10880 | 0.0620621953813088 | 0.441721675137962 | 0.408033218252804 | KLF10/CD109/CSF1/BMP2/PPP3CA/MAFB/ANXA2/FOS/E | 18 | FALSE | FALSE |
| robust_down | BP | GO:0097306 | cellular response to alcohol | 19/1829 | 79/10880 | 0.062184387642582 | 0.441980895892724 | 0.408272669211986 | PTCH1/PIM3/JUP/ADAM15/FOS/AKAP8/RPS6/ADCY1/IT | 19 | FALSE | FALSE |
| robust_down | BP | GO:0009896 | positive regulation of catabolic process | 92/1829 | 471/10880 | 0.0622931923519846 | 0.442144380426689 | 0.408423685393177 | DCN/IRS1/SNX30/ZFP36L2/NUPR1/RACK1/TOM1/IRS2/ | 92 | FALSE | FALSE |
| robust_down | BP | GO:0001783 | B cell apoptotic process | 7/1829 | 22/10880 | 0.0627300352805745 | 0.442199551027087 | 0.408474648338625 | IRS2/ADA/NFKBIZ/BCL10/PKN1/TNFRSF21/BCL6 | 7 | FALSE | FALSE |
| robust_down | BP | GO:0002714 | positive regulation of B cell mediated immunity | 7/1829 | 22/10880 | 0.0627300352805745 | 0.442199551027087 | 0.408474648338625 | STAT6/C3/RIF1/MAD2L2/EXOSC6/TP53BP1/NECTIN2 | 7 | FALSE | FALSE |
| robust_down | BP | GO:0002891 | positive regulation of immunoglobulin mediated immun | 7/1829 | 22/10880 | 0.0627300352805745 | 0.442199551027087 | 0.408474648338625 | STAT6/C3/RIF1/MAD2L2/EXOSC6/TP53BP1/NECTIN2 | 7 | FALSE | FALSE |
| robust_down | BP | GO:0036119 | response to platelet-derived growth factor | 7/1829 | 22/10880 | 0.0627300352805745 | 0.442199551027087 | 0.408474648338625 | PDGFRB/ERRFI1/YES1/PDGFB/TLR4/IQGAP1/HAS2 | 7 | FALSE | FALSE |
| robust_down | BP | GO:0090594 | inflammatory response to wounding | 7/1829 | 22/10880 | 0.0627300352805745 | 0.442199551027087 | 0.408474648338625 | NFKBIZ/DSG2/PPARG/TLR4/TIMP1/GIT1/WDR83 | 7 | FALSE | FALSE |
| robust_down | BP | GO:0043068 | positive regulation of programmed cell death | 82/1829 | 416/10880 | 0.0631086786870081 | 0.443754466971951 | 0.40991097667116 | GSN/LTBR/MMP2/NUPR1/RACK1/AIFM2/CALHM2/SP1/[illegible] | 82 | FALSE | FALSE |
| robust_down | BP | GO:0033157 | regulation of intracellular protein transport | 28/1829 | 125/10880 | 0.0631228457773025 | 0.443754466971951 | 0.40991097667116 | RIPOR1/JUP/EP300/APOD/PRKCD/ZC3H12A/SMAD3/AR | 28 | FALSE | FALSE |
| robust_down | BP | GO:0022602 | ovulation cycle process | 9/1829 | 31/10880 | 0.0636729052956593 | 0.445796849169202 | 0.41179759403171 | MMP2/PDGFRA/SIRT1/NPR2/NRIP1/SCAPER/FOXO3/AD | 9 | FALSE | FALSE |
| robust_down | BP | GO:0030857 | negative regulation of epithelial cell differentiation | 9/1829 | 31/10880 | 0.0636729052956593 | 0.445796849169202 | 0.41179759403171 | SPRY2/HES1/TBX3/FOXJ2/ACVRL1/MSX1/OSR1/DSG2/S | 9 | FALSE | FALSE |
| robust_down | BP | GO:0060711 | labyrinthine layer development | 9/1829 | 31/10880 | 0.0636729052956593 | 0.445796849169202 | 0.41179759403171 | HES1/HS6ST1/GGNBP2/NCOA1/NSDHL/JUNB/PLCD3/SO | 9 | FALSE | FALSE |
| robust_down | BP | GO:1902475 | L-alpha-amino acid transmembrane transport | 12/1829 | 45/10880 | 0.0638563367310978 | 0.446474495488937 | 0.412423558806004 | SLC1A5/SLC7A6/SLC25A13/SLC1A1/CLN8/PSEN1/EPM2A | 12 | FALSE | FALSE |
| robust_down | BP | GO:0048469 | cell maturation | 27/1829 | 120/10880 | 0.0640437979684779 | 0.447178442996702 | 0.413073818875277 | GATA2/PTH1R/KDM1A/SOX18/AXL/LHX6/HES1/C3/RXR | 27 | FALSE | FALSE |
| robust_down | BP | GO:0048589 | developmental growth | 94/1829 | 483/10880 | 0.0647494993571937 | 0.4514941409846 | 0.41706037474999 | TNS2/GAS1/MUSK/SPRY2/DCLK1/PTCH1/FBLN5/SKI/CY | 94 | FALSE | FALSE |
| robust_down | BP | GO:0001906 | cell killing | 26/1829 | 115/10880 | 0.0649303777105701 | 0.451533382378634 | 0.417096623349951 | ICAM1/C3/CTSH/C1R/ATN1/EMP2/C1S/CD55/AZGP1/C7 | 26 | FALSE | FALSE |
| robust_down | BP | GO:0030048 | actin filament-based movement | 26/1829 | 115/10880 | 0.0649303777105701 | 0.451533382378634 | 0.417096623349951 | GSN/WASF2/MYO7A/JUP/MYO9B/SHTN1/EMP2/SCN3A/ | 26 | FALSE | FALSE |
| robust_down | BP | GO:0010038 | response to metal ion | 50/1829 | 242/10880 | 0.0653837551890814 | 0.452801584420552 | 0.418268104374505 | JUND/MCOLN1/CPNE8/ENTPD6/ATF4/VCAM1/SERPINF1 | 50 | FALSE | FALSE |
| robust_down | BP | GO:0031648 | protein destabilization | 13/1829 | 50/10880 | 0.0658779641904367 | 0.452801584420552 | 0.418268104374505 | GSN/ID1/CREBBP/CTSH/EP300/SOX17/BMP2/SIRT1/MYL | 13 | FALSE | FALSE |
| robust_down | BP | GO:0033619 | membrane protein proteolysis | 13/1829 | 50/10880 | 0.0658779641904367 | 0.452801584420552 | 0.418268104374505 | TIMP3/CTSH/TNFRSF1B/RGMA/HM13/MBTPS1/FURIN/F | 13 | FALSE | FALSE |

| set | ONTOLOGY | ID | Description | GeneRatio | BgRatio | pvalue | p.adjust | qvalue | geneID | Count | contains_NPPA | contains_NPPB |
|---|---|---|---|---|---|---|---|---|---|---|---|---|
| robust_down | BP | GO:0042475 | odontogenesis of dentin-containing tooth | 13/1829 | 50/10880 | 0.0658779641904367 | 0.452801584420552 | 0.418268104374505 | LAMA5/CSF1/APCDD1/EDA/PDGFRA/BMP2/ANKRD11/M | 13 | FALSE | FALSE |
| robust_down | BP | GO:1903706 | regulation of hemopoiesis | 57/1829 | 280/10880 | 0.0659493366394315 | 0.452801584420552 | 0.418268104374505 | GATA2/BRD2/BRPF3/ZFP36L2/KLF10/AXL/MALT1/CTNN | 57 | FALSE | FALSE |
| robust_down | BP | GO:0022604 | regulation of cell morphogenesis | 41/1829 | 194/10880 | 0.0662941323921496 | 0.452801584420552 | 0.418268104374505 | PALM/SYNE3/EPS8/CDC42EP2/CYFIP1/PLXNB1/FMNL2/ | 41 | FALSE | FALSE |
| robust_down | BP | GO:0032945 | negative regulation of mononuclear cell proliferation | 14/1829 | 55/10880 | 0.0673327697930727 | 0.452801584420552 | 0.418268104374505 | LRRC32/VSIR/PKN1/DLG5/SLC4A2/CBLB/PLA2G2A/CEBP | 14 | FALSE | FALSE |
| robust_down | BP | GO:0070527 | platelet aggregation | 14/1829 | 55/10880 | 0.0673327697930727 | 0.452801584420552 | 0.418268104374505 | PDGFRA/MMRN1/PRKCD/TMX1/ACTB/CD9/STXBP3/F2R | 14 | FALSE | FALSE |
| robust_down | BP | GO:0150076 | neuroinflammatory response | 14/1829 | 55/10880 | 0.0673327697930727 | 0.452801584420552 | 0.418268104374505 | NUPR1/CALHM2/DAGLA/TNFRSF1B/ADCY1/LDLR/PSEN1 | 14 | FALSE | FALSE |
| robust_down | BP | GO:0010954 | positive regulation of protein processing | 6/1829 | 18/10880 | 0.06744258531884 | 0.452801584420552 | 0.418268104374505 | GSN/ENO1/ANXA2/ANXA2P2/MMP14/SPON1 | 6 | FALSE | FALSE |
| robust_down | BP | GO:0045616 | regulation of keratinocyte differentiation | 6/1829 | 18/10880 | 0.06744258531884 | 0.452801584420552 | 0.418268104374505 | CD109/NCOA3/ZFP36/ERRFI1/SGPP1/AQP3 | 6 | FALSE | FALSE |
| robust_down | BP | GO:0046519 | sphingoid metabolic process | 6/1829 | 18/10880 | 0.06744258531884 | 0.452801584420552 | 0.418268104374505 | SGPP2/ACER3/PLPP3/ACER2/SGPP1/SPTLC1 | 6 | FALSE | FALSE |
| robust_down | BP | GO:0072111 | cell proliferation involved in kidney development | 6/1829 | 18/10880 | 0.06744258531884 | 0.452801584420552 | 0.418268104374505 | PTCH1/PDGFRB/BMP2/EGR1/OSR1/PDGFB | 6 | FALSE | FALSE |
| robust_down | BP | GO:0097320 | plasma membrane tubulation | 6/1829 | 18/10880 | 0.06744258531884 | 0.452801584420552 | 0.418268104374505 | ATP10A/EHD2/FNBP1L/MICALL1/SNX9/BIN3 | 6 | FALSE | FALSE |
| robust_down | BP | GO:1903319 | positive regulation of protein maturation | 6/1829 | 18/10880 | 0.06744258531884 | 0.452801584420552 | 0.418268104374505 | GSN/ENO1/ANXA2/ANXA2P2/MMP14/SPON1 | 6 | FALSE | FALSE |
| robust_down | BP | GO:2000810 | regulation of bicellular tight junction assembly | 6/1829 | 18/10880 | 0.06744258531884 | 0.452801584420552 | 0.418268104374505 | SNAI1/RAC1/ACVRL1/EPHA2/RPS6/NPHP4 | 6 | FALSE | FALSE |
| robust_down | BP | GO:0031401 | positive regulation of protein modification process | 58/1829 | 286/10880 | 0.0680358928177149 | 0.452801584420552 | 0.418268104374505 | MUSK/RACK1/SPRY2/EGFR/KDM1A/RPS2/MALT1/SASH1 | 58 | FALSE | FALSE |
| robust_down | BP | GO:0006911 | phagocytosis, engulfment | 10/1829 | 36/10880 | 0.0681067011873927 | 0.452801584420552 | 0.418268104374505 | GSN/GATA2/C3/GULP1/MARCO/RAC1/ELMO1/ABCA1/N | 10 | FALSE | FALSE |
| robust_down | BP | GO:0045047 | protein targeting to ER | 10/1829 | 36/10880 | 0.0681067011873927 | 0.452801584420552 | 0.418268104374505 | MAN1A1/SEC63/UBL4A/BAG6/SRPRB/SRP19/VPS54/SRP | 10 | FALSE | FALSE |
| robust_down | BP | GO:0048013 | ephrin receptor signaling pathway | 10/1829 | 36/10880 | 0.0681067011873927 | 0.452801584420552 | 0.418268104374505 | MMP2/EPHB6/EPHB4/EPHA2/YES1/NCK1/NCK2/PTK2/G | 10 | FALSE | FALSE |
| robust_down | BP | GO:0150052 | regulation of postsynapse assembly | 10/1829 | 36/10880 | 0.0681067011873927 | 0.452801584420552 | 0.418268104374505 | TRIM47/RAC1/S1PR2/SIGMAR1/ELMO1/SENP1/GNA13/ | 10 | FALSE | FALSE |
| robust_down | BP | GO:0009123 | nucleoside monophosphate metabolic process | 15/1829 | 60/10880 | 0.0683304438351144 | 0.452801584420552 | 0.418268104374505 | DPYD/ADA/RFK/ATIC/CASK/GMPS/PRPS2/SHMT1/CMPK | 15 | FALSE | FALSE |
| robust_down | BP | GO:0097120 | receptor localization to synapse | 15/1829 | 60/10880 | 0.0683304438351144 | 0.452801584420552 | 0.418268104374505 | GPSM2/DBN1/ARHGAP44/EPB41L3/DLG3/CEP112/SHISA | 15 | FALSE | FALSE |
| robust_down | BP | GO:0008584 | male gonad development | 21/1829 | 90/10880 | 0.0684918608472987 | 0.452801584420552 | 0.418268104374505 | GFRA1/NUPR1/ADAM15/HSD17B4/DHX37/ATN1/PDGFR | 21 | FALSE | FALSE |
| robust_down | BP | GO:0010717 | regulation of epithelial to mesenchymal transition | 21/1829 | 90/10880 | 0.0684918608472987 | 0.452801584420552 | 0.418268104374505 | SPRY2/VASN/KDM1A/SNAI1/BMP2/EMP2/TGFBR2/SMA | 21 | FALSE | FALSE |
| robust_down | BP | GO:0032946 | positive regulation of mononuclear cell proliferation | 20/1829 | 85/10880 | 0.0689291135339083 | 0.452801584420552 | 0.418268104374505 | IRS2/HES1/VCAM1/ADA/CSF1/PPP3CA/ANXA1/CD320/C | 20 | FALSE | FALSE |
| robust_down | BP | GO:0002377 | immunoglobulin production | 16/1829 | 65/10880 | 0.0689570474774891 | 0.452801584420552 | 0.418268104374505 | STAT6/MSH6/NFKBIZ/RIF1/PKN1/CTNNBL1/MAD2L2/EX | 16 | FALSE | FALSE |
| robust_down | BP | GO:0007517 | muscle organ development | 55/1829 | 270/10880 | 0.0691430881620169 | 0.452801584420552 | 0.418268104374505 | NEGR1/NUPR1/SKI/EP300/NACA/FOXO4/LAMA5/TGFBR | 55 | FALSE | FALSE |
| robust_down | BP | GO:0016525 | negative regulation of angiogenesis | 19/1829 | 80/10880 | 0.0692269378891088 | 0.452801584420552 | 0.418268104374505 | DCN/KLF4/RELA/SPRY2/FBLN5/TEK/FOXO4/SERPINF1/ | 19 | FALSE | FALSE |
| robust_down | BP | GO:1901343 | negative regulation of vasculature development | 19/1829 | 80/10880 | 0.0692269378891088 | 0.452801584420552 | 0.418268104374505 | DCN/KLF4/RELA/SPRY2/FBLN5/TEK/FOXO4/SERPINF1/ | 19 | FALSE | FALSE |
| robust_down | BP | GO:2000181 | negative regulation of blood vessel morphogenesis | 19/1829 | 80/10880 | 0.0692269378891088 | 0.452801584420552 | 0.418268104374505 | DCN/KLF4/RELA/SPRY2/FBLN5/TEK/FOXO4/SERPINF1/ | 19 | FALSE | FALSE |
| robust_down | BP | GO:0051236 | establishment of RNA localization | 32/1829 | 147/10880 | 0.0692355097434524 | 0.452801584420552 | 0.418268104374505 | POM121/AHCTF1/NUP205/NUP214/HNRNPA2B1/TGFBR | 32 | FALSE | FALSE |
| robust_down | BP | GO:0006470 | protein dephosphorylation | 17/1829 | 70/10880 | 0.0692807526831574 | 0.452801584420552 | 0.418268104374505 | CTDSP2/TNS2/PTPN13/PTPRS/PPP3CA/DUSP1/PPM1D/ | 17 | FALSE | FALSE |
| robust_down | BP | GO:0072009 | nephron epithelium development | 18/1829 | 75/10880 | 0.0693560636274705 | 0.452801584420552 | 0.418268104374505 | ASXL1/PTCH1/CTNNBIP1/HES1/PBX1/LAMA5/LGR4/BMP | 18 | FALSE | FALSE |
| robust_down | BP | GO:0051028 | mRNA transport | 27/1829 | 121/10880 | 0.0697613678236086 | 0.452801584420552 | 0.418268104374505 | POM121/AHCTF1/NUP205/NUP214/HNRNPA2B1/THOC | 27 | FALSE | FALSE |
| robust_down | BP | GO:0002697 | regulation of immune effector process | 47/1829 | 227/10880 | 0.0700786702230156 | 0.452801584420552 | 0.418268104374505 | GATA2/BRD2/SERPING1/STAT6/AXL/MALT1/ICAM1/C3/ | 47 | FALSE | FALSE |
| robust_down | BP | GO:0030513 | positive regulation of BMP signaling pathway | 8/1829 | 27/10880 | 0.070392699392035 | 0.452801584420552 | 0.418268104374505 | HES1/NEO1/ACVRL1/MSX1/ENG/PELO/UBE2O/RBPJ | 8 | FALSE | FALSE |
| robust_down | BP | GO:0042558 | pteridine-containing compound metabolic process | 8/1829 | 27/10880 | 0.070392699392035 | 0.452801584420552 | 0.418268104374505 | ATIC/SHMT1/GGH/MTHFR/SLC25A32/MTHFD1/FPGS/PT | 8 | FALSE | FALSE |
| robust_down | BP | GO:0070306 | lens fiber cell differentiation | 8/1829 | 27/10880 | 0.070392699392035 | 0.452801584420552 | 0.418268104374505 | SPRY2/ATF4/EPHA2/SMAD3/TBC1D20/TMOD1/SPRED2 | 8 | FALSE | FALSE |
| robust_down | BP | GO:0072012 | glomerulus vasculature development | 8/1829 | 27/10880 | 0.070392699392035 | 0.452801584420552 | 0.418268104374505 | HES1/TEK/PDGFRB/PDGFRA/GPR4/EGR1/OSR1/PDGFB | 8 | FALSE | FALSE |
| robust_down | BP | GO:0006895 | Golgi to endosome transport | 5/1829 | 14/10880 | 0.071023851046945 | 0.452801584420552 | 0.418268104374505 | SYS1/KIF16B/EPS15/VPS13A/AP2A1 | 5 | FALSE | FALSE |
| robust_down | BP | GO:0018394 | peptidyl-lysine acetylation | 5/1829 | 14/10880 | 0.071023851046945 | 0.452801584420552 | 0.418268104374505 | CREBBP/EP300/KLF15/BAG6/SIRT1 | 5 | FALSE | FALSE |
| robust_down | BP | GO:0033138 | positive regulation of peptidyl-serine phosphorylation | 5/1829 | 14/10880 | 0.071023851046945 | 0.452801584420552 | 0.418268104374505 | SPRY2/EGFR/RAF1/ARAF/MAD2L2 | 5 | FALSE | FALSE |
| robust_down | BP | GO:0034122 | negative regulation of toll-like receptor signaling pathwa | 5/1829 | 14/10880 | 0.071023851046945 | 0.452801584420552 | 0.418268104374505 | LGR4/PDPK1/ARRB2/OTUD4/YWHAE | 5 | FALSE | FALSE |
| robust_down | BP | GO:0035115 | embryonic forelimb morphogenesis | 5/1829 | 14/10880 | 0.071023851046945 | 0.452801584420552 | 0.418268104374505 | TBX3/MSX1/IFT122/OSR1/RDH10 | 5 | FALSE | FALSE |
| robust_down | BP | GO:0050862 | positive regulation of T cell receptor signaling pathway | 5/1829 | 14/10880 | 0.071023851046945 | 0.452801584420552 | 0.418268104374505 | RELA/ADA/BCL10/NECTIN2/UBR2 | 5 | FALSE | FALSE |
| robust_down | BP | GO:0051151 | negative regulation of smooth muscle cell differentiation | 5/1829 | 14/10880 | 0.071023851046945 | 0.452801584420552 | 0.418268104374505 | FOXO4/MECP2/NFATC3/PDGFB/RBPMS2 | 5 | FALSE | FALSE |
| robust_down | BP | GO:0060546 | negative regulation of necroptotic process | 5/1829 | 14/10880 | 0.071023851046945 | 0.452801584420552 | 0.418268104374505 | BIRC2/BIRC3/RIPK1/SLC25A4/RNF31 | 5 | FALSE | FALSE |
| robust_down | BP | GO:0072207 | metanephric epithelium development | 5/1829 | 14/10880 | 0.071023851046945 | 0.452801584420552 | 0.418268104374505 | HES1/LGR4/OSR1/PKD2/PKD1 | 5 | FALSE | FALSE |
| robust_down | BP | GO:0090280 | positive regulation of calcium ion import | 5/1829 | 14/10880 | 0.071023851046945 | 0.452801584420552 | 0.418268104374505 | PDGFRB/PPP3CA/CASK/PDGFB/CCL2 | 5 | FALSE | FALSE |
| robust_down | BP | GO:0045786 | negative regulation of cell cycle | 56/1829 | 276/10880 | 0.071351405808344 | 0.452801584420552 | 0.418268104374505 | CTDSP2/GAS1/KLF4/ZFP36L2/NUPR1/ZW10/RBBP8/RAD | 56 | FALSE | FALSE |
| robust_down | BP | GO:0021795 | cerebral cortex cell migration | 11/1829 | 41/10880 | 0.0713709578010169 | 0.452801584420552 | 0.418268104374505 | EGFR/LHX6/ZMIZ1/RAC1/SUN2/PSEN1/LAMB1/NDEL1/ | 11 | FALSE | FALSE |
| robust_down | BP | GO:0072171 | mesonephric tubule morphogenesis | 11/1829 | 41/10880 | 0.0713709578010169 | 0.452801584420552 | 0.418268104374505 | PTCH1/CTNNBIP1/HES1/PBX1/LAMA5/LGR4/BMP2/HS3 | 11 | FALSE | FALSE |
| robust_down | BP | GO:0001502 | cartilage condensation | 4/1829 | 10/10880 | 0.0715273607060604 | 0.452801584420552 | 0.418268104374505 | THRA/SOX5/PKD1/MGP | 4 | FALSE | FALSE |
| robust_down | BP | GO:0002643 | regulation of tolerance induction | 4/1829 | 10/10880 | 0.0715273607060604 | 0.452801584420552 | 0.418268104374505 | TGFBR2/CBLB/ITCH/NR5A2 | 4 | FALSE | FALSE |
| robust_down | BP | GO:0003157 | endocardium development | 4/1829 | 10/10880 | 0.0715273607060604 | 0.452801584420552 | 0.418268104374505 | SOX18/SOX17/SMAD4/RBPJ | 4 | FALSE | FALSE |
| robust_down | BP | GO:0006677 | glycosylceramide metabolic process | 4/1829 | 10/10880 | 0.0715273607060604 | 0.452801584420552 | 0.418268104374505 | ST6GALNAC3/GLA/B4GALT3/PRKCD | 4 | FALSE | FALSE |
| robust_down | BP | GO:0010663 | positive regulation of striated muscle cell apoptotic proc | 4/1829 | 10/10880 | 0.0715273607060604 | 0.452801584420552 | 0.418268104374505 | ATP2A2/MAP3K5/SMAD4/BNIP3 | 4 | FALSE | FALSE |
| robust_down | BP | GO:0010666 | positive regulation of cardiac muscle cell apoptotic proc | 4/1829 | 10/10880 | 0.0715273607060604 | 0.452801584420552 | 0.418268104374505 | ATP2A2/MAP3K5/SMAD4/BNIP3 | 4 | FALSE | FALSE |
| robust_down | BP | GO:0010745 | negative regulation of macrophage derived foam cell diff | 4/1829 | 10/10880 | 0.0715273607060604 | 0.452801584420552 | 0.418268104374505 | ABCA1/PPARG/NFKBIA/ABCG1 | 4 | FALSE | FALSE |
| robust_down | BP | GO:0030953 | astral microtubule organization | 4/1829 | 10/10880 | 0.0715273607060604 | 0.452801584420552 | 0.418268104374505 | TPPP/EZR/RAB11A/CEP120 | 4 | FALSE | FALSE |
| robust_down | BP | GO:0031645 | negative regulation of nervous system process | 4/1829 | 10/10880 | 0.0715273607060604 | 0.452801584420552 | 0.418268104374505 | ABCB1/CTSC/TNFRSF21/LPIN1 | 4 | FALSE | FALSE |
| robust_down | BP | GO:0032908 | regulation of transforming growth factor beta1 producti | 4/1829 | 10/10880 | 0.0715273607060604 | 0.452801584420552 | 0.418268104374505 | TSKU/FURIN/CD2AP/ATP6AP2 | 4 | FALSE | FALSE |
| robust_down | BP | GO:0034393 | positive regulation of smooth muscle cell apoptotic proc | 4/1829 | 10/10880 | 0.0715273607060604 | 0.452801584420552 | 0.418268104374505 | BAG1/ATF4/FOXO1/PPARG | 4 | FALSE | FALSE |
| robust_down | BP | GO:0034501 | protein localization to kinetochore | 4/1829 | 10/10880 | 0.0715273607060604 | 0.452801584420552 | 0.418268104374505 | ZW10/IK/CENPQ/CHAMP1 | 4 | FALSE | FALSE |

| set | ONTOLOGY | ID | Description | GeneRatio | BgRatio | pvalue | p.adjust | qvalue | geneID | Count | contains_NPPA | contains_NPPB |
|---|---|---|---|---|---|---|---|---|---|---|---|---|
| robust_down | BP | GO:0035721 | intraciliary retrograde transport | 4/1829 | 10/10880 | 0.0715273607060604 | 0.452801584420552 | 0.418268104374505 | WDR19/IFT122/IFT140/WDR35 | 4 | FALSE | FALSE |
| robust_down | BP | GO:0038092 | nodal signaling pathway | 4/1829 | 10/10880 | 0.0715273607060604 | 0.452801584420552 | 0.418268104374505 | SMAD3/ACVR1B/TGIF1/NCLN | 4 | FALSE | FALSE |
| robust_down | BP | GO:0042481 | regulation of odontogenesis | 4/1829 | 10/10880 | 0.0715273607060604 | 0.452801584420552 | 0.418268104374505 | CSF1/APCDD1/BMP2/MSX1 | 4 | FALSE | FALSE |
| robust_down | BP | GO:0070278 | extracellular matrix constituent secretion | 4/1829 | 10/10880 | 0.0715273607060604 | 0.452801584420552 | 0.418268104374505 | TNFRSF1B/BMP2/RGCC/TNFRSF1A | 4 | FALSE | FALSE |
| robust_down | BP | GO:1901203 | positive regulation of extracellular matrix assembly | 4/1829 | 10/10880 | 0.0715273607060604 | 0.452801584420552 | 0.418268104374505 | SMAD3/SMAD4/RGCC/TGFBR1 | 4 | FALSE | FALSE |
| robust_down | BP | GO:1903083 | protein localization to condensed chromosome | 4/1829 | 10/10880 | 0.0715273607060604 | 0.452801584420552 | 0.418268104374505 | ZW10/IK/CENPQ/CHAMP1 | 4 | FALSE | FALSE |
| robust_down | BP | GO:1904238 | pericyte cell differentiation | 4/1829 | 10/10880 | 0.0715273607060604 | 0.452801584420552 | 0.418268104374505 | GPR4/EPHA2/OSR1/PDGFB | 4 | FALSE | FALSE |
| robust_down | BP | GO:1990700 | nucleolar chromatin organization | 4/1829 | 10/10880 | 0.0715273607060604 | 0.452801584420552 | 0.418268104374505 | SIRT1/PHF2/BAZ2A/SUV39H1 | 4 | FALSE | FALSE |
| robust_down | BP | GO:0006694 | steroid biosynthetic process | 25/1829 | 111/10880 | 0.0718889541279185 | 0.454532246160938 | 0.419866775029316 | SREBF1/GPR146/LSS/APOB/PBX1/SNAI1/CACNA1H/BMP | 25 | FALSE | FALSE |
| robust_down | BP | GO:0046879 | hormone secretion | 40/1829 | 190/10880 | 0.0724215554134338 | 0.457338572359589 | 0.422459073245031 | SREBF1/IRS1/NLGN2/IRS2/PIM3/DOC2B/JAGN1/RPH3A | 40 | FALSE | FALSE |
| robust_down | BP | GO:0022029 | telencephalon cell migration | 12/1829 | 46/10880 | 0.073731067111467 | 0.462772458983422 | 0.427478537698639 | EGFR/LHX6/ZMIZ1/RAC1/SUN2/PSEN1/LAMB1/OGDH/N | 12 | FALSE | FALSE |
| robust_down | BP | GO:0035773 | insulin secretion involved in cellular response to glucose | 12/1829 | 46/10880 | 0.073731067111467 | 0.462772458983422 | 0.427478537698639 | PIM3/JAGN1/SYBU/RAC1/RAF1/NR1D1/STXBP4/NDUFA | 12 | FALSE | FALSE |
| robust_down | BP | GO:0042130 | negative regulation of T cell proliferation | 12/1829 | 46/10880 | 0.073731067111467 | 0.462772458983422 | 0.427478537698639 | LRRC32/VSIR/DLG5/SLC4A2/CBLB/PLA2G2A/CEBPB/ITC | 12 | FALSE | FALSE |
| robust_down | BP | GO:0072078 | nephron tubule morphogenesis | 12/1829 | 46/10880 | 0.073731067111467 | 0.462772458983422 | 0.427478537698639 | PTCH1/CTNNBIP1/HES1/PBX1/LAMA5/LGR4/BMP2/HS3 | 12 | FALSE | FALSE |
| robust_down | BP | GO:0098927 | vesicle-mediated transport between endosomal compar | 12/1829 | 46/10880 | 0.073731067111467 | 0.462772458983422 | 0.427478537698639 | PTPN23/WDR81/STX8/ANKRD27/EMP2/SNX16/PIK3R4/ | 12 | FALSE | FALSE |
| robust_down | BP | GO:0030111 | regulation of Wnt signaling pathway | 52/1829 | 255/10880 | 0.0742489509191566 | 0.465456014703666 | 0.429957428680274 | TMEM88/TLE2/RACK1/EGFR/SKI/CTNNBIP1/JUP/SHISA | 52 | FALSE | FALSE |
| robust_down | BP | GO:0010718 | positive regulation of epithelial to mesenchymal transiti | 13/1829 | 51/10880 | 0.0753844957130194 | 0.469892676531119 | 0.43405572293579 | KDM1A/SNAI1/BMP2/EMP2/TGFBR2/SMAD3/ENG/SDCB | 13 | FALSE | FALSE |
| robust_down | BP | GO:0046546 | development of primary male sexual characteristics | 21/1829 | 91/10880 | 0.0755243627952397 | 0.469892676531119 | 0.43405572293579 | GFRA1/NUPR1/ADAM15/HSD17B4/DHX37/ATN1/PDGFR | 21 | FALSE | FALSE |
| robust_down | BP | GO:0043537 | negative regulation of blood vessel endothelial cell migr | 9/1829 | 32/10880 | 0.0759171820818203 | 0.469892676531119 | 0.43405572293579 | KLF4/JUP/MMRN2/MMRN1/ACVRL1/MECP2/PPARG/RG | 9 | FALSE | FALSE |
| robust_down | BP | GO:0051101 | regulation of DNA binding | 9/1829 | 32/10880 | 0.0759171820818203 | 0.469892676531119 | 0.43405572293579 | SKI/HES1/BCL3/ZNF593/DOT1L/RNF220/PSEN1/PLAUR/ | 9 | FALSE | FALSE |
| robust_down | BP | GO:0001503 | ossification | 60/1829 | 299/10880 | 0.0760282937479325 | 0.469892676531119 | 0.43405572293579 | PTH1R/MMP2/JUND/KLF10/EGFR/PTCH1/SKI/PLXNB1/ | 60 | FALSE | FALSE |
| robust_down | BP | GO:0030324 | lung development | 31/1829 | 143/10880 | 0.0761621684931699 | 0.469892676531119 | 0.43405572293579 | SREBF1/ASXL1/SPRY2/ID1/PHF14/HES1/CTSH/EP300/ | 31 | FALSE | FALSE |
| robust_down | BP | GO:0007189 | adenylate cyclase-activating G protein-coupled receptor | 20/1829 | 86/10880 | 0.0762207772891288 | 0.469892676531119 | 0.43405572293579 | PTH1R/RACK1/LPAR1/GPR161/GPR4/VIPR2/S1PR2/GN | 20 | FALSE | FALSE |
| robust_down | BP | GO:0090100 | positive regulation of transmembrane receptor protein s | 20/1829 | 86/10880 | 0.0762207772891288 | 0.469892676531119 | 0.43405572293579 | HES1/CREBBP/EP300/TGFBR3/BMP2/NEO1/TGFBR2/AC | 20 | FALSE | FALSE |
| robust_down | BP | GO:0046323 | D-glucose import | 14/1829 | 56/10880 | 0.0764800155447393 | 0.469892676531119 | 0.43405572293579 | PID1/IRS1/IRS2/SLC27A4/ACACB/KLF15/SLC2A9/GSK3 | 14 | FALSE | FALSE |
| robust_down | BP | GO:0051092 | positive regulation of NF-kappaB transcription factor act | 14/1829 | 56/10880 | 0.0764800155447393 | 0.469892676531119 | 0.43405572293579 | RELA/RIPK1/RPS6KA5/NPM1/BCL10/DHX9/IRAK1/RPS6K | 14 | FALSE | FALSE |
| robust_down | BP | GO:0001657 | ureteric bud development | 15/1829 | 61/10880 | 0.0771312213455497 | 0.469892676531119 | 0.43405572293579 | PTCH1/CTNNBIP1/HES1/PBX1/LAMA5/LGR4/BMP2/RAR | 15 | FALSE | FALSE |
| robust_down | BP | GO:0001942 | hair follicle development | 15/1829 | 61/10880 | 0.0771312213455497 | 0.469892676531119 | 0.43405572293579 | RELA/EGFR/SOX18/CD109/LAMA5/LGR4/APCDD1/EDA/ | 15 | FALSE | FALSE |
| robust_down | BP | GO:0030901 | midbrain development | 15/1829 | 61/10880 | 0.0771312213455497 | 0.469892676531119 | 0.43405572293579 | KDM7A/HES1/RAD1/RAC1/MSX1/NR4A2/NDRG2/DLG5/ | 15 | FALSE | FALSE |
| robust_down | BP | GO:0048706 | embryonic skeletal system development | 15/1829 | 61/10880 | 0.0771312213455497 | 0.469892676531119 | 0.43405572293579 | WDR19/KIAA1217/PBX1/PDGFRA/TGFBR2/SMAD3/MMP | 15 | FALSE | FALSE |
| robust_down | BP | GO:0021537 | telencephalon development | 40/1829 | 191/10880 | 0.077314789943502 | 0.469892676531119 | 0.43405572293579 | EGFR/KDM1A/SKI/LHX6/HES1/PTPRS/LPAR1/EIF2B5/S | 40 | FALSE | FALSE |
| robust_down | BP | GO:0006641 | triglyceride metabolic process | 16/1829 | 66/10880 | 0.0774259790275861 | 0.469892676531119 | 0.43405572293579 | SREBF1/APOB/C3/LPIN2/ACSL1/FUT1/SIRT1/PCK2/GPAT | 16 | FALSE | FALSE |
| robust_down | BP | GO:0009268 | response to pH | 7/1829 | 23/10880 | 0.0776011387013356 | 0.469892676531119 | 0.43405572293579 | CLCN7/MCOLN1/SERPINF1/GPR4/HVCN1/GNAQ/GNA11 | 7 | FALSE | FALSE |
| robust_down | BP | GO:0023019 | signal transduction involved in regulation of gene expres | 7/1829 | 23/10880 | 0.0776011387013356 | 0.469892676531119 | 0.43405572293579 | RELA/SOX17/PDGFRA/SMAD3/MSX1/TLR4/NFKBIA | 7 | FALSE | FALSE |
| robust_down | BP | GO:0032469 | endoplasmic reticulum calcium ion homeostasis | 7/1829 | 23/10880 | 0.0776011387013356 | 0.469892676531119 | 0.43405572293579 | ATP2A2/PSEN1/RAP1GDS1/CLCC1/TMCO1/THADA/SELE | 7 | FALSE | FALSE |
| robust_down | BP | GO:0034250 | positive regulation of amide metabolic process | 7/1829 | 23/10880 | 0.0776011387013356 | 0.469892676531119 | 0.43405572293579 | RELA/SP1/PRKCD/GSK3A/NSMAF/TNFRSF1A/ABCG1 | 7 | FALSE | FALSE |
| robust_down | BP | GO:0042572 | retinol metabolic process | 7/1829 | 23/10880 | 0.0776011387013356 | 0.469892676531119 | 0.43405572293579 | ADH1B/RDH10/RETSAT/AKR1C3/ALDH1A3/ADH1C/RDH1 | 7 | FALSE | FALSE |
| robust_down | BP | GO:0045540 | regulation of cholesterol biosynthetic process | 7/1829 | 23/10880 | 0.0776011387013356 | 0.469892676531119 | 0.43405572293579 | SREBF1/GPR146/APOB/MBTPS1/LPCAT3/QKI/ABCG1 | 7 | FALSE | FALSE |
| robust_down | BP | GO:0048679 | regulation of axon regeneration | 7/1829 | 23/10880 | 0.0776011387013356 | 0.469892676531119 | 0.43405572293579 | KLF4/PTPRS/CERS2/RGMA/NEO1/STK24/ADAM17 | 7 | FALSE | FALSE |
| robust_down | BP | GO:0055090 | acylglycerol homeostasis | 7/1829 | 23/10880 | 0.0776011387013356 | 0.469892676531119 | 0.43405572293579 | FUNDC2/SIRT1/FITM2/XBP1/GPIHBP1/RORA/OSBPL8 | 7 | FALSE | FALSE |
| robust_down | BP | GO:0060544 | regulation of necroptotic process | 7/1829 | 23/10880 | 0.0776011387013356 | 0.469892676531119 | 0.43405572293579 | BIRC2/BIRC3/RIPK1/SLC25A4/SPATA2/ITCH/RNF31 | 7 | FALSE | FALSE |
| robust_down | BP | GO:0070328 | triglyceride homeostasis | 7/1829 | 23/10880 | 0.0776011387013356 | 0.469892676531119 | 0.43405572293579 | FUNDC2/SIRT1/FITM2/XBP1/GPIHBP1/RORA/OSBPL8 | 7 | FALSE | FALSE |
| robust_down | BP | GO:0106118 | regulation of sterol biosynthetic process | 7/1829 | 23/10880 | 0.0776011387013356 | 0.469892676531119 | 0.43405572293579 | SREBF1/GPR146/APOB/MBTPS1/LPCAT3/QKI/ABCG1 | 7 | FALSE | FALSE |
| robust_down | BP | GO:0150077 | regulation of neuroinflammatory response | 7/1829 | 23/10880 | 0.0776011387013356 | 0.469892676531119 | 0.43405572293579 | NUPR1/CALHM2/DAGLA/TNFRSF1B/LDLR/NR1D1/CTSC | 7 | FALSE | FALSE |
| robust_down | BP | GO:1905562 | regulation of vascular endothelial cell proliferation | 7/1829 | 23/10880 | 0.0776011387013356 | 0.469892676531119 | 0.43405572293579 | SP1/AKT3/PPARG/PDPK1/CCL2/FLT1/ADAM17 | 7 | FALSE | FALSE |
| robust_down | BP | GO:0002429 | immune response-activating cell surface receptor signal | 45/1829 | 218/10880 | 0.0780081420586606 | 0.471802765291406 | 0.435820136384066 | RELA/MALT1/C3/CREBBP/EP300/TNIP2/ADA/EIF2B5/NF | 45 | FALSE | FALSE |
| robust_down | BP | GO:0007623 | circadian rhythm | 33/1829 | 154/10880 | 0.0787114053398007 | 0.475498091109019 | 0.439233633549181 | SREBF1/JUND/KLF10/ID1/EP300/ATF4/ADA/LGR4/EGR | 33 | FALSE | FALSE |
| robust_down | BP | GO:0032386 | regulation of intracellular transport | 47/1829 | 229/10880 | 0.0789618447001826 | 0.476452442318549 | 0.440115199968231 | GAS1/RIPOR1/JUP/EP300/PTPN23/APOD/NUP214/ANX | 47 | FALSE | FALSE |
| robust_down | BP | GO:0030888 | regulation of B cell proliferation | 10/1829 | 37/10880 | 0.0798696602446192 | 0.48024312630166 | 0.4436167826889 | IRS2/ADA/CD320/PKN1/TNFRSF21/TLR4/BCL6/NCKAP1L | 10 | FALSE | FALSE |
| robust_down | BP | GO:0031641 | regulation of myelination | 10/1829 | 37/10880 | 0.0798696602446192 | 0.48024312630166 | 0.4436167826889 | TPPP/TNFRSF1B/RARA/PARD3/NRDC/ZPR1/CTSC/TNFRS | 10 | FALSE | FALSE |
| robust_down | BP | GO:0045599 | negative regulation of fat cell differentiation | 10/1829 | 37/10880 | 0.0798696602446192 | 0.48024312630166 | 0.4436167826889 | GATA2/ASXL1/ZFP36L2/JDP2/BMP2/FOXO1/SIRT1/SMA | 10 | FALSE | FALSE |
| robust_down | BP | GO:0140014 | mitotic nuclear division | 41/1829 | 197/10880 | 0.0805405845554577 | 0.483712858058594 | 0.446821891006968 | STAG1/EPS8/ANKLE2/ZW10/PDGFRB/STAG2/CDK5RAP2/ | 41 | FALSE | FALSE |
| robust_down | BP | GO:0006836 | neurotransmitter transport | 28/1829 | 128/10880 | 0.0807143892746567 | 0.484192372447388 | 0.447264834630228 | CADPS2/DOC2B/RPH3AL/UNC13B/NAPA/DVL1/SYN2/PP | 28 | FALSE | FALSE |
| robust_down | BP | GO:0030168 | platelet activation | 23/1829 | 102/10880 | 0.0808152487373405 | 0.484233693887809 | 0.447303004639234 | AXL/THBD/FUNDC2/PDGFRA/MMRN1/GNAQ/PRKCD/TN | 23 | FALSE | FALSE |
| robust_down | BP | GO:0048598 | embryonic morphogenesis | 79/1829 | 405/10880 | 0.0810256331550493 | 0.484930415386723 | 0.447946589800272 | GATA2/BRD2/KLF4/MMP2/RACK1/SPRY2/SOX18/WDR19 | 79 | FALSE | FALSE |
| robust_down | BP | GO:0040008 | regulation of growth | 84/1829 | 433/10880 | 0.0818524135875204 | 0.48879474448066 | 0.451516200995137 | MUSK/RACK1/EGFR/PTCH1/WRN/PTPRS/SH3BP4/ADAM | 84 | FALSE | FALSE |
| robust_down | BP | GO:0035107 | appendage morphogenesis | 22/1829 | 97/10880 | 0.0819558818613022 | 0.48879474448066 | 0.451516200995137 | WDR19/PTCH1/SKI/CREBBP/PBX1/ZNF219/TBX3/MSX1/ | 22 | FALSE | FALSE |
| robust_down | BP | GO:0035108 | limb morphogenesis | 22/1829 | 97/10880 | 0.0819558818613022 | 0.48879474448066 | 0.451516200995137 | WDR19/PTCH1/SKI/CREBBP/PBX1/ZNF219/TBX3/MSX1/ | 22 | FALSE | FALSE |
| robust_down | BP | GO:0048232 | male gamete generation | 65/1829 | 328/10880 | 0.0822739506925302 | 0.490124471582206 | 0.452744514793577 | BRD2/PHC2/TTLL5/SPATA6/AXL/CNTLN/PTCH1/APOB/S | 65 | FALSE | FALSE |
| robust_down | BP | GO:0035592 | establishment of protein localization to extracellular reg | 50/1829 | 246/10880 | 0.082394166729725 | 0.490273835055743 | 0.452882486874701 | SREBF1/IRS1/ARL4D/NLGN2/IRS2/LRRC32/PIM3/DOC2 | 50 | FALSE | FALSE |
| robust_down | BP | GO:0016447 | somatic recombination of immunoglobulin gene segmen | 11/1829 | 42/10880 | 0.0826472138391221 | 0.491212333232983 | 0.453749409312827 | STAT6/MSH6/NFKBIZ/RIF1/MAD2L2/EXOSC6/LIG4/IL27 | 11 | FALSE | FALSE |
| robust_down | BP | GO:0030336 | negative regulation of cell migration | 47/1829 | 230/10880 | 0.0836877808323457 | 0.495470223462255 | 0.457682566210039 | DCN/KLF4/JUP/ADAM15/ING1/ADA/PTPN23/TGFBR3/S | 47 | FALSE | FALSE |

| set | ONTOLOGY | ID | Description | GeneRatio | BgRatio | pvalue | p.adjust | qvalue | geneID | Count | contains_NPPA | contains_NPPB |
|---|---|---|---|---|---|---|---|---|---|---|---|---|
| robust_down | BP | GO:0044403 | biological process involved in symbiotic interaction | 33/1829 | 155/10880 | 0.0845266353965313 | 0.495470223462255 | 0.457682566210039 | NMT2/EGFR/AXL/ILF3/ICAM1/SLC1A5/NPC1/AGTR1/CD | 33 | FALSE | FALSE |
| robust_down | BP | GO:0051289 | protein homotetramerization | 12/1829 | 47/10880 | 0.084532671628016 | 0.495470223462255 | 0.457682566210039 | MCOLN1/ACACB/CRTC2/KCNJ12/SHMT1/PKD2/TRPM7/ | 12 | FALSE | FALSE |
| robust_down | BP | GO:0072088 | nephron epithelium morphogenesis | 12/1829 | 47/10880 | 0.084532671628016 | 0.495470223462255 | 0.457682566210039 | PTCH1/CTNNBIP1/HES1/PBX1/LAMA5/LGR4/BMP2/HS3 | 12 | FALSE | FALSE |
| robust_down | BP | GO:0010837 | regulation of keratinocyte proliferation | 8/1829 | 28/10880 | 0.0846415477229216 | 0.495470223462255 | 0.457682566210039 | PTCH1/CD109/AREG/CASK/ZFP36/STXBP4/PRKD1/HAS2 | 8 | FALSE | FALSE |
| robust_down | BP | GO:0046320 | regulation of fatty acid oxidation | 8/1829 | 28/10880 | 0.0846415477229216 | 0.495470223462255 | 0.457682566210039 | IRS1/IRS2/ACACB/ACADVL/LONP2/FMO2/CPT1A/MLYCD | 8 | FALSE | FALSE |
| robust_down | BP | GO:0061384 | heart trabecula morphogenesis | 8/1829 | 28/10880 | 0.0846415477229216 | 0.495470223462255 | 0.457682566210039 | NACA/TEK/TGFBR3/ENG/SOS1/ADAMTS1/TGFBR1/RBPJ | 8 | FALSE | FALSE |
| robust_down | BP | GO:0062098 | regulation of programmed necrotic cell death | 8/1829 | 28/10880 | 0.0846415477229216 | 0.495470223462255 | 0.457682566210039 | NUPR1/BIRC2/BIRC3/RIPK1/SLC25A4/SPATA2/ITCH/RNF | 8 | FALSE | FALSE |
| robust_down | BP | GO:1902253 | regulation of intrinsic apoptotic signaling pathway by p5 | 8/1829 | 28/10880 | 0.0846415477229216 | 0.495470223462255 | 0.457682566210039 | ZNF385A/KDM1A/RRN3/SIRT1/MSX1/HNRNPK/EIF5A/T[illegible] | 8 | FALSE | FALSE |
| robust_down | BP | GO:0072089 | stem cell proliferation | 19/1829 | 82/10880 | 0.0848865246772833 | 0.495470223462255 | 0.457682566210039 | KDM1A/SOX18/PTCH1/CD109/PBX1/SOX17/TBX3/TGFB[illegible] | 19 | FALSE | FALSE |
| robust_down | BP | GO:0009583 | detection of light stimulus | 6/1829 | 19/10880 | 0.0850943426672027 | 0.495470223462255 | 0.457682566210039 | NMT2/CEP250/GNAQ/RGS9BP/GNA11/BEST1 | 6 | FALSE | FALSE |
| robust_down | BP | GO:0038166 | angiotensin-activated signaling pathway | 6/1829 | 19/10880 | 0.0850943426672027 | 0.495470223462255 | 0.457682566210039 | PPP3CA/RAC1/AGTR1/FAM114A1/PLA2G2A/RAP1GDS1 | 6 | FALSE | FALSE |
| robust_down | BP | GO:0042044 | fluid transport | 6/1829 | 19/10880 | 0.0850943426672027 | 0.495470223462255 | 0.457682566210039 | HYAL2/AQP3/LARGE1/SLC5A1/INPP5K/HAS2 | 6 | FALSE | FALSE |
| robust_down | BP | GO:0051895 | negative regulation of focal adhesion assembly | 6/1829 | 19/10880 | 0.0850943426672027 | 0.495470223462255 | 0.457682566210039 | ARHGAP6/APOD/ACVRL1/MMP14/FAM107A/CORO1C | 6 | FALSE | FALSE |
| robust_down | BP | GO:0061450 | trophoblast cell migration | 6/1829 | 19/10880 | 0.0850943426672027 | 0.495470223462255 | 0.457682566210039 | MMP2/ITGB4/SMAD3/ACVR1B/TGFBR1/TIMP1 | 6 | FALSE | FALSE |
| robust_down | BP | GO:0061709 | reticulophagy | 6/1829 | 19/10880 | 0.0850943426672027 | 0.495470223462255 | 0.457682566210039 | SNX30/RETREG2/ULK1/ATG2B/BNIP3/UBA5 | 6 | FALSE | FALSE |
| robust_down | BP | GO:0090110 | COPII-coated vesicle cargo loading | 6/1829 | 19/10880 | 0.0850943426672027 | 0.495470223462255 | 0.457682566210039 | PREB/SEC24C/TBC1D20/SEC23B/MIA3/SURF4 | 6 | FALSE | FALSE |
| robust_down | BP | GO:0150118 | negative regulation of cell-substrate junction organizati | 6/1829 | 19/10880 | 0.0850943426672027 | 0.495470223462255 | 0.457682566210039 | ARHGAP6/APOD/ACVRL1/MMP14/FAM107A/CORO1C | 6 | FALSE | FALSE |
| robust_down | BP | GO:0046890 | regulation of lipid biosynthetic process | 29/1829 | 134/10880 | 0.0855090677618488 | 0.497323054375629 | 0.459394088652822 | SREBF1/GPR146/APOB/C3/SNAI1/BMP2/ACADVL/WDTC | 29 | FALSE | FALSE |
| robust_down | BP | GO:0006898 | receptor-mediated endocytosis | 41/1829 | 198/10880 | 0.0857296247240887 | 0.497492893049089 | 0.459550974367099 | C3/AP2A2/LPAR1/MARCO/LYVE1/IGF2R/HGS/RAC1/STO | 41 | FALSE | FALSE |
| robust_down | BP | GO:0010812 | negative regulation of cell-substrate adhesion | 13/1829 | 52/10880 | 0.085731358243274 | 0.497492893049089 | 0.459550974367099 | CORO2B/ADAM15/ARHGAP6/APOD/CASK/ACVRL1/MM[illegible] | 13 | FALSE | FALSE |
| robust_down | BP | GO:0009791 | post-embryonic development | 17/1829 | 72/10880 | 0.086192777549155 | 0.499607854567825 | 0.461504635696263 | KLF4/MORC3/APOB/ATN1/SZT2/IGF2R/MECP2/NR4A2/ | 17 | FALSE | FALSE |
| robust_down | BP | GO:0016126 | sterol biosynthetic process | 14/1829 | 57/10880 | 0.0863951526017072 | 0.500218226243368 | 0.462068456611378 | SREBF1/GPR146/LSS/APOB/DHCR7/NSDHL/MBTPS1/EB[illegible] | 14 | FALSE | FALSE |
| robust_down | BP | GO:0035050 | embryonic heart tube development | 16/1829 | 67/10880 | 0.0865483300290842 | 0.500501620077207 | 0.462330237059481 | SOX18/HES1/SOX17/DVL1/TBX3/TGFBR2/SMAD3/BBS7/ | 16 | FALSE | FALSE |
| robust_down | BP | GO:0044091 | membrane biogenesis | 15/1829 | 62/10880 | 0.0866383553481212 | 0.500501620077207 | 0.462330237059481 | NLGN2/ANKLE2/EMP2/MAFB/ANXA2/JOSD1/UBXN2A/R | 15 | FALSE | FALSE |
| robust_down | BP | GO:0031960 | response to corticosteroid | 24/1829 | 108/10880 | 0.0867541001840115 | 0.500609046190606 | 0.462429470185772 | ZFP36L2/SERPINF1/AREG/ANXA1/DUSP1/FOS/PCK2/ET | 24 | FALSE | FALSE |
| robust_down | BP | GO:0009409 | response to cold | 9/1829 | 33/10880 | 0.0895038746611544 | 0.51245940680992 | 0.473376048207883 | MCRIP2/FOXO1/ACADVL/THRA/TMEM135/NFE2L1/NFK[illegible] | 9 | FALSE | FALSE |
| robust_down | BP | GO:0030851 | granulocyte differentiation | 9/1829 | 33/10880 | 0.0895038746611544 | 0.51245940680992 | 0.473376048207883 | GATA2/JAGN1/RARA/FASN/PRDM16/CLPB/SP3/FAM3C/ | 9 | FALSE | FALSE |
| robust_down | BP | GO:0043516 | regulation of DNA damage response, signal transduction | 9/1829 | 33/10880 | 0.0895038746611544 | 0.51245940680992 | 0.473376048207883 | ZNF385A/KDM1A/SNAI1/NPM1/SIRT1/MSX1/DDX5/SPR | 9 | FALSE | FALSE |
| robust_down | BP | GO:0046677 | response to antibiotic | 9/1829 | 33/10880 | 0.0895038746611544 | 0.51245940680992 | 0.473376048207883 | KDM1A/ID1/EHMT1/HYAL2/ABCB1/ENDOG/VPS54/ALP | 9 | FALSE | FALSE |
| robust_down | BP | GO:0060391 | positive regulation of SMAD protein signal transduction | 9/1829 | 33/10880 | 0.0895038746611544 | 0.51245940680992 | 0.473376048207883 | TGFBR3/BMP2/TGFBR2/ACVRL1/SMAD3/ENG/ATOH8/S | 9 | FALSE | FALSE |
| robust_down | BP | GO:0070266 | necroptotic process | 9/1829 | 33/10880 | 0.0895038746611544 | 0.51245940680992 | 0.473376048207883 | BIRC2/BIRC3/RIPK1/SLC25A4/PYGL/SPATA2/TRPM7/ITC | 9 | FALSE | FALSE |
| robust_down | BP | GO:0099563 | modification of synaptic structure | 9/1829 | 33/10880 | 0.0895038746611544 | 0.51245940680992 | 0.473376048207883 | CYFIP1/BAIAP2/AGAP1/ARHGAP44/CAP1/RAP1B/RHOB | 9 | FALSE | FALSE |
| robust_down | BP | GO:0050673 | epithelial cell proliferation | 61/1829 | 308/10880 | 0.0906749390548561 | 0.515518593323938 | 0.476201922030263 | GATA2/NUPR1/STAT6/EGFR/PTCH1/CD109/IRS2/LIMS2 | 61 | FALSE | FALSE |
| robust_down | BP | GO:0097305 | response to alcohol | 38/1829 | 183/10880 | 0.0920495337586938 | 0.515518593323938 | 0.476201922030263 | SREBF1/RELA/EEF1B2/JUND/EPS8/PTCH1/PIM3/JUP/B | 38 | FALSE | FALSE |
| robust_down | BP | GO:0000070 | mitotic sister chromatid segregation | 29/1829 | 135/10880 | 0.0921581477310636 | 0.515518593323938 | 0.476201922030263 | STAG1/ZW10/STAG2/CDK5RAP2/DIS3L2/DUSP1/ANAPC | 29 | FALSE | FALSE |
| robust_down | BP | GO:0002440 | production of molecular mediator of immune response | 29/1829 | 135/10880 | 0.0921581477310636 | 0.515518593323938 | 0.476201922030263 | STAT6/AXL/MALT1/MSH6/TNFRSF1B/NFKBIZ/CD55/RIF1 | 29 | FALSE | FALSE |
| robust_down | BP | GO:0043583 | ear development | 29/1829 | 135/10880 | 0.0921581477310636 | 0.515518593323938 | 0.476201922030263 | GATA2/SPRY2/WDR19/MYO7A/HES1/CECR2/DVL1/BMP | 29 | FALSE | FALSE |
| robust_down | BP | GO:0045055 | regulated exocytosis | 29/1829 | 135/10880 | 0.0921581477310636 | 0.515518593323938 | 0.476201922030263 | CADPS2/GATA2/DOC2B/ANXA3/RPH3AL/UNC13B/NAPA | 29 | FALSE | FALSE |
| robust_down | BP | GO:0001675 | acrosome assembly | 5/1829 | 15/10880 | 0.0923391542088095 | 0.515518593323938 | 0.476201922030263 | TBC1D20/POC1B/VPS13B/NECTIN2/AGFG2 | 5 | FALSE | FALSE |
| robust_down | BP | GO:0001780 | neutrophil homeostasis | 5/1829 | 15/10880 | 0.0923391542088095 | 0.515518593323938 | 0.476201922030263 | AXL/CSF1/ANXA1/MTHFD1/PIK3CB | 5 | FALSE | FALSE |
| robust_down | BP | GO:0006825 | copper ion transport | 5/1829 | 15/10880 | 0.0923391542088095 | 0.515518593323938 | 0.476201922030263 | STEAP4/CUTC/STEAP3/SLC31A2/SLC11A2 | 5 | FALSE | FALSE |
| robust_down | BP | GO:0010866 | regulation of triglyceride biosynthetic process | 5/1829 | 15/10880 | 0.0923391542088095 | 0.515518593323938 | 0.476201922030263 | SREBF1/C3/SIRT1/LDLR/TMX1 | 5 | FALSE | FALSE |
| robust_down | BP | GO:0032691 | negative regulation of interleukin-1 beta production | 5/1829 | 15/10880 | 0.0923391542088095 | 0.515518593323938 | 0.476201922030263 | ELF4/ZC3H12A/ERRFI1/ARRB2/GIT1 | 5 | FALSE | FALSE |
| robust_down | BP | GO:0033631 | cell-cell adhesion mediated by integrin | 5/1829 | 15/10880 | 0.0923391542088095 | 0.515518593323938 | 0.476201922030263 | VCAM1/ADA/PLPP3/DPP4/ITGA5 | 5 | FALSE | FALSE |
| robust_down | BP | GO:0035902 | response to immobilization stress | 5/1829 | 15/10880 | 0.0923391542088095 | 0.515518593323938 | 0.476201922030263 | FOXO4/CERS2/FOS/GOT1/FOXO3 | 5 | FALSE | FALSE |
| robust_down | BP | GO:0036037 | CD8-positive, alpha-beta T cell activation | 5/1829 | 15/10880 | 0.0923391542088095 | 0.515518593323938 | 0.476201922030263 | VSIR/SLC4A2/SH3RF1/NCKAP1L/ZBTB7B | 5 | FALSE | FALSE |
| robust_down | BP | GO:0043328 | protein transport to vacuole involved in ubiquitin-depen | 5/1829 | 15/10880 | 0.0923391542088095 | 0.515518593323938 | 0.476201922030263 | PTPN23/HGS/VPS37C/UBAP1/STAM2 | 5 | FALSE | FALSE |
| robust_down | BP | GO:0043506 | regulation of JUN kinase activity | 5/1829 | 15/10880 | 0.0923391542088095 | 0.515518593323938 | 0.476201922030263 | SASH1/MAP3K4/AIDA/HIPK3/DNAJA1 | 5 | FALSE | FALSE |
| robust_down | BP | GO:0048670 | regulation of collateral sprouting | 5/1829 | 15/10880 | 0.0923391542088095 | 0.515518593323938 | 0.476201922030263 | PTPRS/RGMA/ULK1/IST1/NGF | 5 | FALSE | FALSE |
| robust_down | BP | GO:0052547 | regulation of peptidase activity | 5/1829 | 15/10880 | 0.0923391542088095 | 0.515518593323938 | 0.476201922030263 | SERPINB8/VSIR/TANK/SERPINB9/TIMP1 | 5 | FALSE | FALSE |
| robust_down | BP | GO:0071467 | cellular response to pH | 5/1829 | 15/10880 | 0.0923391542088095 | 0.515518593323938 | 0.476201922030263 | MCOLN1/GPR4/HVCN1/GNAQ/GNA11 | 5 | FALSE | FALSE |
| robust_down | BP | GO:0140718 | facultative heterochromatin formation | 5/1829 | 15/10880 | 0.0923391542088095 | 0.515518593323938 | 0.476201922030263 | EHMT1/SIRT1/PHF2/BAZ2A/SUV39H1 | 5 | FALSE | FALSE |
| robust_down | BP | GO:1901096 | regulation of autophagosome maturation | 5/1829 | 15/10880 | 0.0923391542088095 | 0.515518593323938 | 0.476201922030263 | TOM1/TBC1D25/TMEM39A/CALCOCO2/PHF23 | 5 | FALSE | FALSE |
| robust_down | BP | GO:1903729 | regulation of plasma membrane organization | 5/1829 | 15/10880 | 0.0923391542088095 | 0.515518593323938 | 0.476201922030263 | GSN/AHNAK/ANXA2/ATP10A/SYTL4 | 5 | FALSE | FALSE |
| robust_down | BP | GO:1905038 | regulation of membrane lipid metabolic process | 5/1829 | 15/10880 | 0.0923391542088095 | 0.515518593323938 | 0.476201922030263 | PRKCD/ORMDL2/SAMD8/NSMAF/TNFRSF1A | 5 | FALSE | FALSE |
| robust_down | BP | GO:0061005 | cell differentiation involved in kidney development | 10/1829 | 38/10880 | 0.0928059551343415 | 0.51616624020033 | 0.47680017530634 | ASXL1/PTCH1/HES1/GPR4/KLF15/OSR1/CD2AP/PDGFB/ | 10 | FALSE | FALSE |
| robust_down | BP | GO:0061178 | regulation of insulin secretion involved in cellular respo | 10/1829 | 38/10880 | 0.0928059551343415 | 0.51616624020033 | 0.47680017530634 | PIM3/JAGN1/SYBU/RAC1/NR1D1/STXBP4/NDUFAF2/PR[illegible] | 10 | FALSE | FALSE |
| robust_down | BP | GO:0061383 | trabecula morphogenesis | 10/1829 | 38/10880 | 0.0928059551343415 | 0.51616624020033 | 0.47680017530634 | MMP2/NACA/TEK/TGFBR3/ENG/SOS1/ADAMTS1/TGFBR | 10 | FALSE | FALSE |
| robust_down | BP | GO:0048285 | organelle fission | 62/1829 | 314/10880 | 0.0928558324598692 | 0.51616624020033 | 0.47680017530634 | DCN/STAG1/EPS8/ANKLE2/ZW10/RAD1/PDGFRB/STAG2 | 62 | FALSE | FALSE |
| robust_down | BP | GO:0050671 | positive regulation of lymphocyte proliferation | 19/1829 | 83/10880 | 0.0935200887351983 | 0.518739523414937 | 0.479177203853115 | IRS2/HES1/VCAM1/ADA/PPP3CA/ANXA1/CD320/CD55/T | 19 | FALSE | FALSE |
| robust_down | BP | GO:1900182 | positive regulation of protein localization to nucleus | 19/1829 | 83/10880 | 0.0935200887351983 | 0.518739523414937 | 0.479177203853115 | CREBBP/JUP/MCOLN1/EP300/NPM1/PRKCD/ZC3H12A/S | 19 | FALSE | FALSE |
| robust_down | BP | GO:0002313 | mature B cell differentiation involved in immune respon | 7/1829 | 24/10880 | 0.0943444143670827 | 0.51974004983266 | 0.480101423870262 | PHF14/ADA/NFKBIZ/BCL3/XBP1/DOCK11/BCL6 | 7 | FALSE | FALSE |

| set | ONTOLOGY | ID | Description | GeneRatio | BgRatio | pvalue | p.adjust | qvalue | geneID | Count | contains_NPPA | contains_NPPB |
|---|---|---|---|---|---|---|---|---|---|---|---|---|
| robust_down | BP | GO:0006972 | hyperosmotic response | 7/1829 | 24/10880 | 0.0943444143670827 | 0.51974004983266 | 0.480101423870262 | WNK3/RAC1/PKN1/ERRFI1/ABCB1/PDPK1/NFAT5 | 7 | FALSE | FALSE |
| robust_down | BP | GO:0070633 | transepithelial transport | 7/1829 | 24/10880 | 0.0943444143670827 | 0.51974004983266 | 0.480101423870262 | CLCN7/SLC1A1/ACTB/ABCB1/SLC5A1/PRKD1/BEST1 | 7 | FALSE | FALSE |
| robust_down | BP | GO:0071634 | regulation of transforming growth factor beta productio | 7/1829 | 24/10880 | 0.0943444143670827 | 0.51974004983266 | 0.480101423870262 | KLF15/TSKU/SMAD3/FURIN/CD2AP/SMAD4/ATP6AP2 | 7 | FALSE | FALSE |
| robust_down | BP | GO:0072530 | purine-containing compound transmembrane transport | 7/1829 | 24/10880 | 0.0943444143670827 | 0.51974004983266 | 0.480101423870262 | SLC25A4/SLC43A3/SLC22A3/LRRC8A/LRRC8C/SLC25A24 | 7 | FALSE | FALSE |
| robust_down | BP | GO:2000515 | negative regulation of CD4-positive, alpha-beta T cell act | 7/1829 | 24/10880 | 0.0943444143670827 | 0.51974004983266 | 0.480101423870262 | ANXA1/VSIR/ZC3H12A/CBLB/ITCH/BCL6/ZBTB7B | 7 | FALSE | FALSE |
| robust_down | BP | GO:0030323 | respiratory tube development | 31/1829 | 146/10880 | 0.0948029240221121 | 0.51974004983266 | 0.480101423870262 | SREBF1/ASXL1/SPRY2/ID1/PHF14/HES1/CTSH/EP300/ | 31 | FALSE | FALSE |
| robust_down | BP | GO:0007283 | spermatogenesis | 63/1829 | 320/10880 | 0.0950159720888553 | 0.51974004983266 | 0.480101423870262 | BRD2/PHC2/TTLL5/SPATA6/AXL/CNTLN/PTCH1/APOB/S | 63 | FALSE | FALSE |
| robust_down | BP | GO:0042116 | macrophage activation | 17/1829 | 73/10880 | 0.0955670563329022 | 0.51974004983266 | 0.480101423870262 | JUND/CALHM2/TNIP2/LCN10/ZC3H12A/LDLR/NR4A1/AD | 17 | FALSE | FALSE |
| robust_down | BP | GO:2000736 | regulation of stem cell differentiation | 17/1829 | 73/10880 | 0.0955670563329022 | 0.51974004983266 | 0.480101423870262 | ZFP36L2/CDK13/HES1/SETD1A/SOX17/PDGFRA/MTA2/ | 17 | FALSE | FALSE |
| robust_down | BP | GO:0006665 | sphingolipid metabolic process | 27/1829 | 125/10880 | 0.0961408643306064 | 0.51974004983266 | 0.480101423870262 | SMPD4/SGPP2/ST6GALNAC3/CERS2/FUT1/ACER3/GLA/ | 27 | FALSE | FALSE |
| robust_down | BP | GO:0030010 | establishment of cell polarity | 27/1829 | 125/10880 | 0.0961408643306064 | 0.51974004983266 | 0.480101423870262 | GSN/UST/GPSM2/RACK1/SPRY2/HES1/ZW10/SHTN1/CD | 27 | FALSE | FALSE |
| robust_down | BP | GO:0033363 | secretory granule organization | 12/1829 | 48/10880 | 0.0962694469059651 | 0.51974004983266 | 0.480101423870262 | ZNF385A/AP3S2/LYST/ABCA1/TBC1D20/POC1B/SRGN/F | 12 | FALSE | FALSE |
| robust_down | BP | GO:0070849 | response to epidermal growth factor | 12/1829 | 48/10880 | 0.0962694469059651 | 0.51974004983266 | 0.480101423870262 | ZFP36L2/EGFR/BAIAP2/FOS/PTPN12/ZFP36/ERRFI1/PDP | 12 | FALSE | FALSE |
| robust_down | BP | GO:0031644 | regulation of nervous system process | 16/1829 | 68/10880 | 0.0963313861330316 | 0.51974004983266 | 0.480101423870262 | NLGN2/TPPP/BAIAP2/TNFRSF1B/UNC13B/DVL1/S1PR2/ | 16 | FALSE | FALSE |
| robust_down | BP | GO:0032103 | positive regulation of response to external stimulus | 89/1829 | 465/10880 | 0.0966278228329283 | 0.51974004983266 | 0.480101423870262 | PEPD/RELA/NUPR1/SASH1/THBD/C3/PTPRS/CREBBP/BI | 89 | FALSE | FALSE |
| robust_down | BP | GO:0035418 | protein localization to synapse | 15/1829 | 63/10880 | 0.096859242108358 | 0.51974004983266 | 0.480101423870262 | GPSM2/NLGN2/BAIAP2/DVL1/ARHGAP44/EPB41L3/DLG | 15 | FALSE | FALSE |
| robust_down | BP | GO:0045833 | negative regulation of lipid metabolic process | 15/1829 | 63/10880 | 0.096859242108358 | 0.51974004983266 | 0.480101423870262 | SREBF1/ACACB/SNAI1/BMP2/APOD/ACADVL/WDTC1/SI | 15 | FALSE | FALSE |
| robust_down | BP | GO:1902806 | regulation of cell cycle G1/S phase transition | 30/1829 | 141/10880 | 0.0969522601797997 | 0.51974004983266 | 0.480101423870262 | CTDSP2/KLF4/EGFR/ANXA1/JADE1/CDK2/KLF11/PKD2 | 30 | FALSE | FALSE |
| robust_down | BP | GO:0006369 | termination of RNA polymerase II transcription | 4/1829 | 11/10880 | 0.0979366560037866 | 0.51974004983266 | 0.480101423870262 | SSU72/XRN2/MAZ/SETX | 4 | FALSE | FALSE |
| robust_down | BP | GO:0006704 | glucocorticoid biosynthetic process | 4/1829 | 11/10880 | 0.0979366560037866 | 0.51974004983266 | 0.480101423870262 | CACNA1H/BMP2/ATP1A1/NR5A2 | 4 | FALSE | FALSE |
| robust_down | BP | GO:0007028 | cytoplasm organization | 4/1829 | 11/10880 | 0.0979366560037866 | 0.51974004983266 | 0.480101423870262 | ZMIZ1/RRN3/SOS1/NAGLU | 4 | FALSE | FALSE |
| robust_down | BP | GO:0010225 | response to UV-C | 4/1829 | 11/10880 | 0.0979366560037866 | 0.51974004983266 | 0.480101423870262 | WRN/BCL3/MAP3K4/DCUN1D3 | 4 | FALSE | FALSE |
| robust_down | BP | GO:0010633 | negative regulation of epithelial cell migration | 4/1829 | 11/10880 | 0.0979366560037866 | 0.51974004983266 | 0.480101423870262 | PTPN23/PTPRG/CD63/CORO1C | 4 | FALSE | FALSE |
| robust_down | BP | GO:0010988 | regulation of low-density lipoprotein particle clearance | 4/1829 | 11/10880 | 0.0979366560037866 | 0.51974004983266 | 0.480101423870262 | ANXA2/MYLIP/LDLR/HNRNPK | 4 | FALSE | FALSE |
| robust_down | BP | GO:0032905 | transforming growth factor beta1 production | 4/1829 | 11/10880 | 0.0979366560037866 | 0.51974004983266 | 0.480101423870262 | TSKU/FURIN/CD2AP/ATP6AP2 | 4 | FALSE | FALSE |
| robust_down | BP | GO:0043558 | regulation of translational initiation in response to stress | 4/1829 | 11/10880 | 0.0979366560037866 | 0.51974004983266 | 0.480101423870262 | NPM1/NCK1/NCK2/EIF2AK4 | 4 | FALSE | FALSE |
| robust_down | BP | GO:0045064 | T-helper 2 cell differentiation | 4/1829 | 11/10880 | 0.0979366560037866 | 0.51974004983266 | 0.480101423870262 | RARA/ANXA1/BCL3/BCL6 | 4 | FALSE | FALSE |
| robust_down | BP | GO:0048681 | negative regulation of axon regeneration | 4/1829 | 11/10880 | 0.0979366560037866 | 0.51974004983266 | 0.480101423870262 | PTPRS/CERS2/RGMA/NEO1 | 4 | FALSE | FALSE |
| robust_down | BP | GO:0050482 | arachidonate secretion | 4/1829 | 11/10880 | 0.0979366560037866 | 0.51974004983266 | 0.480101423870262 | ANXA1/PLA2G2A/PLA2G12A/PLA2G5 | 4 | FALSE | FALSE |
| robust_down | BP | GO:0051124 | synaptic assembly at neuromuscular junction | 4/1829 | 11/10880 | 0.0979366560037866 | 0.51974004983266 | 0.480101423870262 | MUSK/LARGE1/KCNJ8/MYCBP2 | 4 | FALSE | FALSE |
| robust_down | BP | GO:0060099 | regulation of phagocytosis, engulfment | 4/1829 | 11/10880 | 0.0979366560037866 | 0.51974004983266 | 0.480101423870262 | GATA2/C3/NCKAP1L/CD36 | 4 | FALSE | FALSE |
| robust_down | BP | GO:0060100 | positive regulation of phagocytosis, engulfment | 4/1829 | 11/10880 | 0.0979366560037866 | 0.51974004983266 | 0.480101423870262 | GATA2/C3/NCKAP1L/CD36 | 4 | FALSE | FALSE |
| robust_down | BP | GO:0071361 | cellular response to ethanol | 4/1829 | 11/10880 | 0.0979366560037866 | 0.51974004983266 | 0.480101423870262 | RPS6/ITPR2/PRKCE/CYBB | 4 | FALSE | FALSE |
| robust_down | BP | GO:0090336 | positive regulation of brown fat cell differentiation | 4/1829 | 11/10880 | 0.0979366560037866 | 0.51974004983266 | 0.480101423870262 | HNRNPU/PIM1/RREB1/ZBTB7B | 4 | FALSE | FALSE |
| robust_down | BP | GO:0098974 | postsynaptic actin cytoskeleton organization | 4/1829 | 11/10880 | 0.0979366560037866 | 0.51974004983266 | 0.480101423870262 | WASF2/DBNL/ACTB/EZR | 4 | FALSE | FALSE |
| robust_down | BP | GO:1903963 | arachidonate transport | 4/1829 | 11/10880 | 0.0979366560037866 | 0.51974004983266 | 0.480101423870262 | ANXA1/PLA2G2A/PLA2G12A/PLA2G5 | 4 | FALSE | FALSE |
| robust_down | BP | GO:1903978 | regulation of microglial cell activation | 4/1829 | 11/10880 | 0.0979366560037866 | 0.51974004983266 | 0.480101423870262 | CALHM2/LDLR/NR1D1/CTSC | 4 | FALSE | FALSE |
| robust_down | BP | GO:1904044 | response to aldosterone | 4/1829 | 11/10880 | 0.0979366560037866 | 0.51974004983266 | 0.480101423870262 | HCN2/SH3RF1/SGK1/CYBB | 4 | FALSE | FALSE |
| robust_down | BP | GO:1905153 | regulation of membrane invagination | 4/1829 | 11/10880 | 0.0979366560037866 | 0.51974004983266 | 0.480101423870262 | GATA2/C3/NCKAP1L/CD36 | 4 | FALSE | FALSE |
| robust_down | BP | GO:1905155 | positive regulation of membrane invagination | 4/1829 | 11/10880 | 0.0979366560037866 | 0.51974004983266 | 0.480101423870262 | GATA2/C3/NCKAP1L/CD36 | 4 | FALSE | FALSE |
| robust_down | BP | GO:1905809 | negative regulation of synapse organization | 4/1829 | 11/10880 | 0.0979366560037866 | 0.51974004983266 | 0.480101423870262 | NEGR1/PTPN13/NFATC4/CBLN1 | 4 | FALSE | FALSE |
| robust_down | BP | GO:0008285 | negative regulation of cell population proliferation | 93/1829 | 488/10880 | 0.0988132460502708 | 0.523852527671858 | 0.483900258435483 | PMP22/TNS2/GATA2/PTH1R/KLF4/NEGR1/NUPR1/MOR | 93 | FALSE | FALSE |
| robust_down | BP | GO:0009306 | protein secretion | 49/1829 | 244/10880 | 0.0994640827590014 | 0.524447016723367 | 0.484449408034781 | SREBF1/IRS1/ARL4D/NLGN2/IRS2/PIM3/DOC2B/JAGN1 | 49 | FALSE | FALSE |
| robust_down | BP | GO:0062012 | regulation of small molecule metabolic process | 49/1829 | 244/10880 | 0.0994640827590014 | 0.524447016723367 | 0.484449408034781 | PID1/SREBF1/IRS1/PTH1R/NUPR1/GPR146/ZFP92/IRS | 49 | FALSE | FALSE |
| robust_down | BP | GO:0070665 | positive regulation of leukocyte proliferation | 21/1829 | 94/10880 | 0.0994706421855572 | 0.524447016723367 | 0.484449408034781 | IRS2/HES1/VCAM1/ADA/CSF1/PPP3CA/ANXA1/CD320/C | 21 | FALSE | FALSE |
| robust_down | BP | GO:0006605 | protein targeting | 53/1829 | 266/10880 | 0.0999543036740717 | 0.524447016723367 | 0.484449408034781 | SREBF1/MAN1A1/SEC63/NACA/UBL4A/SSR2/SNX16/HG | 53 | FALSE | FALSE |
| robust_down | BP | GO:1903320 | regulation of protein modification by small protein conj | 42/1829 | 206/10880 | 0.100151344776817 | 0.524447016723367 | 0.484449408034781 | RELA/SPRY2/KDM1A/RPS2/MALT1/SASH1/BIRC2/BIRC | 42 | FALSE | FALSE |
| robust_down | BP | GO:0007163 | establishment or maintenance of cell polarity | 37/1829 | 179/10880 | 0.100391489219058 | 0.524447016723367 | 0.484449408034781 | GSN/UST/GPSM2/RACK1/SPRY2/HES1/ZW10/TEK/SHTN | 37 | FALSE | FALSE |
| robust_down | BP | GO:0000132 | establishment of mitotic spindle orientation | 8/1829 | 29/10880 | 0.100452009607212 | 0.524447016723367 | 0.484449408034781 | GPSM2/SPRY2/ZW10/CDK5RAP2/MCPH1/GPSM1/NDEL1 | 8 | FALSE | FALSE |
| robust_down | BP | GO:0001782 | B cell homeostasis | 8/1829 | 29/10880 | 0.100452009607212 | 0.524447016723367 | 0.484449408034781 | ADA/BCL10/PKN1/BBIP1/SOS1/SPNS2/DOCK11/NCKAP1 | 8 | FALSE | FALSE |
| robust_down | BP | GO:0009593 | detection of chemical stimulus | 8/1829 | 29/10880 | 0.100452009607212 | 0.524447016723367 | 0.484449408034781 | KCNIP2/AZGP1/NR4A1/ENG/TLR4/C4B/SLC11A2/RYR2 | 8 | FALSE | FALSE |
| robust_down | BP | GO:0034381 | plasma lipoprotein particle clearance | 8/1829 | 29/10880 | 0.100452009607212 | 0.524447016723367 | 0.484449408034781 | APOB/SOAT1/ANXA2/MYLIP/LDLR/HNRNPK/GPIHBP1/C | 8 | FALSE | FALSE |
| robust_down | BP | GO:0045104 | intermediate filament cytoskeleton organization | 8/1829 | 29/10880 | 0.100452009607212 | 0.524447016723367 | 0.484449408034781 | RAF1/PPL/PLEC/CLN8/VPS54/DSP/NDEL1/AGFG2 | 8 | FALSE | FALSE |
| robust_down | BP | GO:0045429 | positive regulation of nitric oxide biosynthetic process | 8/1829 | 29/10880 | 0.100452009607212 | 0.524447016723367 | 0.484449408034781 | KLF4/SMAD3/PKD2/NFATC3/PIK3CB/TLR4/TICAM1/CD3 | 8 | FALSE | FALSE |
| robust_down | BP | GO:0046636 | negative regulation of alpha-beta T cell activation | 8/1829 | 29/10880 | 0.100452009607212 | 0.524447016723367 | 0.484449408034781 | ANXA1/VSIR/ZC3H12A/SLC4A2/CBLB/ITCH/BCL6/ZBTB7B | 8 | FALSE | FALSE |
| robust_down | BP | GO:0051642 | centrosome localization | 8/1829 | 29/10880 | 0.100452009607212 | 0.524447016723367 | 0.484449408034781 | GPSM2/TMEM201/AKAP9/TBCCD1/SUN2/PARD3/EZR/N | 8 | FALSE | FALSE |
| robust_down | BP | GO:0061842 | microtubule organizing center localization | 8/1829 | 29/10880 | 0.100452009607212 | 0.524447016723367 | 0.484449408034781 | GPSM2/TMEM201/AKAP9/TBCCD1/SUN2/PARD3/EZR/N | 8 | FALSE | FALSE |
| robust_down | BP | GO:0071692 | protein localization to extracellular region | 50/1829 | 250/10880 | 0.102277569836332 | 0.533437568184837 | 0.492754283826863 | SREBF1/IRS1/ARL4D/NLGN2/IRS2/PIM3/DOC2B/JAGN1 | 50 | FALSE | FALSE |
| robust_down | BP | GO:0030522 | intracellular receptor signaling pathway | 67/1829 | 344/10880 | 0.103448421566181 | 0.536388656911293 | 0.495480304074861 | SREBF1/ASXL1/PEPD/RELA/JUND/KDM1A/PTPRS/BIRC2 | 67 | FALSE | FALSE |
| robust_down | BP | GO:0001935 | endothelial cell proliferation | 27/1829 | 126/10880 | 0.103637005324843 | 0.536388656911293 | 0.495480304074861 | GATA2/SP1/TEK/MMRN2/FUT1/AGTR1/ACVRL1/EPHA2/ | 27 | FALSE | FALSE |
| robust_down | BP | GO:2000045 | regulation of G1/S transition of mitotic cell cycle | 27/1829 | 126/10880 | 0.103637005324843 | 0.536388656911293 | 0.495480304074861 | CTDSP2/KLF4/EGFR/ANXA1/JADE1/CDK2/KLF11/PKD2 | 27 | FALSE | FALSE |
| robust_down | BP | GO:0002790 | peptide secretion | 33/1829 | 158/10880 | 0.103699148667539 | 0.536388656911293 | 0.495480304074861 | SREBF1/IRS1/NLGN2/IRS2/PIM3/DOC2B/JAGN1/RPH3AL | 33 | FALSE | FALSE |

| set | ONTOLOGY | ID | Description | GeneRatio | BgRatio | pvalue | p.adjust | qvalue | geneID | Count | contains_NPPA | contains_NPPB |
|---|---|---|---|---|---|---|---|---|---|---|---|---|
| robust_down | BP | GO:0019751 | polyol metabolic process | 18/1829 | 79/10880 | 0.104186919510465 | 0.536388656911293 | 0.495480304074861 | PTH1R/IP6K1/SGPP2/NUDT4/IMPA2/ACER3/PTAFR/PLP[illegible] | 18 | FALSE | FALSE |
| robust_down | BP | GO:1905952 | regulation of lipid localization | 23/1829 | 105/10880 | 0.104318465569216 | 0.536388656911293 | 0.495480304074861 | PTCH1/IRS2/PLTP/APOB/C3/RXRA/ACACB/ACSL1/PLIN2 | 23 | FALSE | FALSE |
| robust_down | BP | GO:0001658 | branching involved in ureteric bud morphogenesis | 9/1829 | 34/10880 | 0.104429120126815 | 0.536388656911293 | 0.495480304074861 | PTCH1/CTNNBIP1/PBX1/LAMA5/LGR4/BMP2/HS3ST3B1 | 9 | FALSE | FALSE |
| robust_down | BP | GO:0006040 | amino sugar metabolic process | 9/1829 | 34/10880 | 0.104429120126815 | 0.536388656911293 | 0.495480304074861 | MGAT1/CHST7/UAP1/GFPT2/GNPDA2/LARGE1/NANS/C | 9 | FALSE | FALSE |
| robust_down | BP | GO:0014911 | positive regulation of smooth muscle cell migration | 9/1829 | 34/10880 | 0.104429120126815 | 0.536388656911293 | 0.495480304074861 | LPAR1/FOXO4/PDGFRB/ADAMTS1/XBP1/PDGFB/TLR4/H | 9 | FALSE | FALSE |
| robust_down | BP | GO:0060999 | positive regulation of dendritic spine development | 9/1829 | 34/10880 | 0.104429120126815 | 0.536388656911293 | 0.495480304074861 | NLGN2/LPAR1/BAIAP2/DBN1/RAC1/DLG5/PSEN1/FMR1 | 9 | FALSE | FALSE |
| robust_down | BP | GO:0006390 | mitochondrial transcription | 6/1829 | 20/10880 | 0.105029333363768 | 0.536388656911293 | 0.495480304074861 | KANSL1/SLC25A33/FOXO3/TWNK/METTL4/MTERF3 | 6 | FALSE | FALSE |
| robust_down | BP | GO:0006743 | ubiquinone metabolic process | 6/1829 | 20/10880 | 0.105029333363768 | 0.536388656911293 | 0.495480304074861 | AIFM2/UBIAD1/ADCK2/COQ8A/PDSS2/PPTC7 | 6 | FALSE | FALSE |
| robust_down | BP | GO:0032620 | interleukin-17 production | 6/1829 | 20/10880 | 0.105029333363768 | 0.536388656911293 | 0.495480304074861 | VSIR/RFTN1/IL27RA/TLR4/NCKAP1L/ZBTB7B | 6 | FALSE | FALSE |
| robust_down | BP | GO:0032660 | regulation of interleukin-17 production | 6/1829 | 20/10880 | 0.105029333363768 | 0.536388656911293 | 0.495480304074861 | VSIR/RFTN1/IL27RA/TLR4/NCKAP1L/ZBTB7B | 6 | FALSE | FALSE |
| robust_down | BP | GO:0032689 | negative regulation of type II interferon production | 6/1829 | 20/10880 | 0.105029333363768 | 0.536388656911293 | 0.495480304074861 | AXL/RARA/VSIR/ZC3H12A/IL1RL1/TLR4 | 6 | FALSE | FALSE |
| robust_down | BP | GO:0035162 | embryonic hemopoiesis | 6/1829 | 20/10880 | 0.105029333363768 | 0.536388656911293 | 0.495480304074861 | GATA2/ATF4/PBX1/TPO/TGFBR2/THOC5 | 6 | FALSE | FALSE |
| robust_down | BP | GO:0048745 | smooth muscle tissue development | 6/1829 | 20/10880 | 0.105029333363768 | 0.536388656911293 | 0.495480304074861 | PTCH1/NPR2/OSR1/PKD2/ENG/ZFAND5 | 6 | FALSE | FALSE |
| robust_down | BP | GO:0060037 | pharyngeal system development | 6/1829 | 20/10880 | 0.105029333363768 | 0.536388656911293 | 0.495480304074861 | PTCH1/HES1/ADGRF5/ECE1/TGFBR1/MEGF8 | 6 | FALSE | FALSE |
| robust_down | BP | GO:0071676 | negative regulation of mononuclear cell migration | 6/1829 | 20/10880 | 0.105029333363768 | 0.536388656911293 | 0.495480304074861 | APOD/DUSP1/MIA3/IL27RA/CCL2/BCR | 6 | FALSE | FALSE |
| robust_down | BP | GO:1900151 | regulation of nuclear-transcribed mRNA catabolic proce | 6/1829 | 20/10880 | 0.105029333363768 | 0.536388656911293 | 0.495480304074861 | ZFP36L2/ZFP36/DHX9/HNRNPU/SYNCRIP/PABPC1 | 6 | FALSE | FALSE |
| robust_down | BP | GO:1905523 | positive regulation of macrophage migration | 6/1829 | 20/10880 | 0.105029333363768 | 0.536388656911293 | 0.495480304074861 | CSF1/MMP14/C3AR1/PTK2/CMKLR1/CCL2 | 6 | FALSE | FALSE |
| robust_down | BP | GO:0007611 | learning or memory | 35/1829 | 169/10880 | 0.105395602795278 | 0.537726278419869 | 0.496715910203488 | CLSTN2/MUSK/ZNF385A/EGFR/EP300/EIF4EBP2/SERPI | 35 | FALSE | FALSE |
| robust_down | BP | GO:0042552 | myelination | 26/1829 | 121/10880 | 0.105938996082249 | 0.539964042346022 | 0.498783008260638 | PMP22/SKI/LPAR1/PLLP/TPPP/TNFRSF1B/EIF2B5/RARA | 26 | FALSE | FALSE |
| robust_down | BP | GO:0030072 | peptide hormone secretion | 32/1829 | 153/10880 | 0.106209064590775 | 0.540650499005009 | 0.499417111442624 | SREBF1/IRS1/NLGN2/IRS2/PIM3/DOC2B/JAGN1/RPH3AL | 32 | FALSE | FALSE |
| robust_down | BP | GO:0007346 | regulation of mitotic cell cycle | 73/1829 | 378/10880 | 0.106314102721476 | 0.540650499005009 | 0.499417111442624 | CTDSP2/GAS1/KLF4/ZFP36L2/EGFR/PTCH1/PIM3/HES | 73 | FALSE | FALSE |
| robust_down | BP | GO:0007338 | single fertilization | 16/1829 | 69/10880 | 0.106778487340985 | 0.540650499005009 | 0.499417111442624 | CNTLN/CECR2/UNC13B/CACNA1H/SERPINA5/HVCN1/N[illegible] | 16 | FALSE | FALSE |
| robust_down | BP | GO:0086001 | cardiac muscle cell action potential | 16/1829 | 69/10880 | 0.106778487340985 | 0.540650499005009 | 0.499417111442624 | JUP/KCNIP2/SCN3A/AKAP9/ATP2A2/DSG2/HCN2/YWHA | 16 | FALSE | FALSE |
| robust_down | BP | GO:0006509 | membrane protein ectodomain proteolysis | 10/1829 | 39/10880 | 0.106913032890763 | 0.540650499005009 | 0.499417111442624 | TIMP3/TNFRSF1B/RGMA/FURIN/PSEN1/TIMP4/NRDC/T | 10 | FALSE | FALSE |
| robust_down | BP | GO:0046888 | negative regulation of hormone secretion | 10/1829 | 39/10880 | 0.106913032890763 | 0.540650499005009 | 0.499417111442624 | SREBF1/IRS1/PIM3/JAGN1/FOXO1/KCNJ11/SYTL4/NDUF | 10 | FALSE | FALSE |
| robust_down | BP | GO:1903539 | protein localization to postsynaptic membrane | 10/1829 | 39/10880 | 0.106913032890763 | 0.540650499005009 | 0.499417111442624 | GPSM2/ARHGAP44/EPB41L3/RAB8A/OLFM1/RAB11A/ST | 10 | FALSE | FALSE |
| robust_down | BP | GO:1905517 | macrophage migration | 10/1829 | 39/10880 | 0.106913032890763 | 0.540650499005009 | 0.499417111442624 | MMP2/CSF1/MMP14/CD9/C3AR1/PTK2/CMKLR1/CORO | 10 | FALSE | FALSE |
| robust_down | BP | GO:0044843 | cell cycle G1/S phase transition | 39/1829 | 191/10880 | 0.107886715030472 | 0.542013470854305 | 0.500676134536482 | CTDSP2/KLF4/EGFR/RBBP8/POLE/BCAT1/PPP3CA/ANX | 39 | FALSE | FALSE |
| robust_down | BP | GO:0016485 | protein processing | 34/1829 | 164/10880 | 0.107999555539834 | 0.542013470854305 | 0.500676134536482 | GSN/GAS1/PTCH1/THBD/CTSH/C1R/ENO1/C1S/MAFB/A | 34 | FALSE | FALSE |
| robust_down | BP | GO:2001235 | positive regulation of apoptotic signaling pathway | 25/1829 | 116/10880 | 0.108273838139825 | 0.542013470854305 | 0.500676134536482 | LTBR/MMP2/NUPR1/RACK1/SP1/CTSH/RIPK1/NFATC4/[illegible] | 25 | FALSE | FALSE |
| robust_down | BP | GO:0030193 | regulation of blood coagulation | 11/1829 | 44/10880 | 0.108322195731516 | 0.542013470854305 | 0.500676134536482 | SERPING1/THBD/PDGFRA/ANXA2/TFPI/PRKCD/TMX1/CD | 11 | FALSE | FALSE |
| robust_down | BP | GO:0038084 | vascular endothelial growth factor signaling pathway | 11/1829 | 44/10880 | 0.108322195731516 | 0.542013470854305 | 0.500676134536482 | DCN/RELA/SPRY2/PDGFRB/PDGFRA/JCAD/CD63/PIK3CB | 11 | FALSE | FALSE |
| robust_down | BP | GO:0042149 | cellular response to glucose starvation | 11/1829 | 44/10880 | 0.108322195731516 | 0.542013470854305 | 0.500676134536482 | ATF4/SZT2/PLIN2/PIK3R4/SIRT1/ZC3H12A/YWHAZ/FO | 11 | FALSE | FALSE |
| robust_down | BP | GO:0050709 | negative regulation of protein secretion | 11/1829 | 44/10880 | 0.108322195731516 | 0.542013470854305 | 0.500676134536482 | SREBF1/IRS1/PIM3/JAGN1/NEO1/FOXO1/KCNJ11/SYTL4 | 11 | FALSE | FALSE |
| robust_down | BP | GO:0097300 | programmed necrotic cell death | 11/1829 | 44/10880 | 0.108322195731516 | 0.542013470854305 | 0.500676134536482 | NUPR1/BIRC2/BIRC3/RIPK1/SLC25A4/PYGL/SPATA2/MA | 11 | FALSE | FALSE |
| robust_down | BP | GO:1900046 | regulation of hemostasis | 11/1829 | 44/10880 | 0.108322195731516 | 0.542013470854305 | 0.500676134536482 | SERPING1/THBD/PDGFRA/ANXA2/TFPI/PRKCD/TMX1/CD | 11 | FALSE | FALSE |
| robust_down | BP | GO:0032922 | circadian regulation of gene expression | 14/1829 | 59/10880 | 0.108553795373166 | 0.542013470854305 | 0.500676134536482 | ATF4/LGR4/EGR1/USP2/SIRT1/PPP1CC/NRIP1/RAI1/N | 14 | FALSE | FALSE |
| robust_down | BP | GO:0043543 | protein acylation | 14/1829 | 59/10880 | 0.108553795373166 | 0.542013470854305 | 0.500676134536482 | NMT2/CREBBP/EP300/KLF15/FOXO1/BAG6/GLUL/SIRT | 14 | FALSE | FALSE |
| robust_down | BP | GO:0019827 | stem cell population maintenance | 31/1829 | 148/10880 | 0.108782128246687 | 0.542013470854305 | 0.500676134536482 | GATA2/KLF4/ZFP36L2/KLF10/SKI/HES1/ING1/NCOA3/F | 31 | FALSE | FALSE |
| robust_down | BP | GO:0050766 | positive regulation of phagocytosis | 12/1829 | 49/10880 | 0.108941453269178 | 0.542013470854305 | 0.500676134536482 | GATA2/C3/IL15RA/TUB/C4A/CCL2/FCN3/C4B/BCR/PLA2 | 12 | FALSE | FALSE |
| robust_down | BP | GO:0072028 | nephron morphogenesis | 12/1829 | 49/10880 | 0.108941453269178 | 0.542013470854305 | 0.500676134536482 | PTCH1/CTNNBIP1/HES1/PBX1/LAMA5/LGR4/BMP2/HS3 | 12 | FALSE | FALSE |
| robust_down | BP | GO:0030178 | negative regulation of Wnt signaling pathway | 28/1829 | 132/10880 | 0.10895508582023 | 0.542013470854305 | 0.500676134536482 | TMEM88/TLE2/RACK1/CTNNBIP1/SHISA3/TLE1/APCDD1 | 28 | FALSE | FALSE |
| robust_down | BP | GO:0010827 | regulation of D-glucose transmembrane transport | 13/1829 | 54/10880 | 0.108970688104999 | 0.542013470854305 | 0.500676134536482 | PID1/IRS1/IRS2/C3/KLF15/YES1/STXBP4/GSK3A/STXBP | 13 | FALSE | FALSE |
| robust_down | BP | GO:0050672 | negative regulation of lymphocyte proliferation | 13/1829 | 54/10880 | 0.108970688104999 | 0.542013470854305 | 0.500676134536482 | LRRC32/VSIR/PKN1/DLG5/SLC4A2/CBLB/PLA2G2A/CEBP | 13 | FALSE | FALSE |
| robust_down | BP | GO:0009566 | fertilization | 20/1829 | 90/10880 | 0.110438072023797 | 0.54878243504207 | 0.5069288551912 | CNTLN/APOB/CECR2/UNC13B/CACNA1H/SERPINA5/HVC | 20 | FALSE | FALSE |
| robust_down | BP | GO:2000377 | regulation of reactive oxygen species metabolic process | 24/1829 | 111/10880 | 0.110637959304074 | 0.54924605423304 | 0.507357115883809 | PID1/FBLN5/BIRC2/AKR1C1/RIPK1/PDGFRB/FOXO1/RA | 24 | FALSE | FALSE |
| robust_down | BP | GO:0051174 | regulation of phosphorus metabolic process | 83/1829 | 435/10880 | 0.111127438681434 | 0.551145035154407 | 0.509111268646415 | PID1/PTH1R/GPRC5A/MUSK/NUPR1/RACK1/SPRY2/EGF[illegible] | 83 | FALSE | FALSE |
| robust_down | BP | GO:0045930 | negative regulation of mitotic cell cycle | 35/1829 | 170/10880 | 0.112203258965489 | 0.554692186496958 | 0.512387892048422 | CTDSP2/GAS1/KLF4/ZFP36L2/ZW10/RBBP8/FOXO4/STK | 35 | FALSE | FALSE |
| robust_down | BP | GO:0006405 | RNA export from nucleus | 19/1829 | 85/10880 | 0.112417240737004 | 0.554692186496958 | 0.512387892048422 | POM121/NUP214/HNRNPA2B1/THOC6/NUP153/FMR1/ | 19 | FALSE | FALSE |
| robust_down | BP | GO:0010893 | positive regulation of steroid biosynthetic process | 7/1829 | 25/10880 | 0.112922006158333 | 0.554692186496958 | 0.512387892048422 | SREBF1/GPR146/MBTPS1/NR1D1/QKI/NR5A2/ABCG1 | 7 | FALSE | FALSE |
| robust_down | BP | GO:0034311 | diol metabolic process | 7/1829 | 25/10880 | 0.112922006158333 | 0.554692186496958 | 0.512387892048422 | SGPP2/ACER3/PLPP3/ACER2/SGPP1/SPTLC1/PTS | 7 | FALSE | FALSE |
| robust_down | BP | GO:0035025 | positive regulation of Rho protein signal transduction | 7/1829 | 25/10880 | 0.112922006158333 | 0.554692186496958 | 0.512387892048422 | PLXNB1/LPAR1/TEK/GPR4/RAC1/MCF2L/ADGRG1 | 7 | FALSE | FALSE |
| robust_down | BP | GO:0035994 | response to muscle stretch | 7/1829 | 25/10880 | 0.112922006158333 | 0.554692186496958 | 0.512387892048422 | GSN/RELA/RAF1/FOS/PTK2/NFKBIA/RYR2 | 7 | FALSE | FALSE |
| robust_down | BP | GO:0051457 | maintenance of protein location in nucleus | 7/1829 | 25/10880 | 0.112922006158333 | 0.554692186496958 | 0.512387892048422 | MORC3/SYNE1/TOPORS/SUN2/HNRNPU/TAF8/RANGAP | 7 | FALSE | FALSE |
| robust_down | BP | GO:0070570 | regulation of neuron projection regeneration | 7/1829 | 25/10880 | 0.112922006158333 | 0.554692186496958 | 0.512387892048422 | KLF4/PTPRS/CERS2/RGMA/NEO1/STK24/ADAM17 | 7 | FALSE | FALSE |
| robust_down | BP | GO:1903725 | regulation of phospholipid metabolic process | 7/1829 | 25/10880 | 0.112922006158333 | 0.554692186496958 | 0.512387892048422 | PRKCD/LDLR/ADGRF5/XBP1/PDGFB/MTMR3/LPIN1 | 7 | FALSE | FALSE |
| robust_down | BP | GO:0001508 | action potential | 23/1829 | 106/10880 | 0.113026740893034 | 0.554692186496958 | 0.512387892048422 | JUP/KCNIP2/SCN3A/KCNJ11/AKAP9/ATP2A2/NPR2/GP | 23 | FALSE | FALSE |
| robust_down | BP | GO:0001936 | regulation of endothelial cell proliferation | 23/1829 | 106/10880 | 0.113026740893034 | 0.554692186496958 | 0.512387892048422 | GATA2/SP1/TEK/MMRN2/FUT1/AGTR1/ACVRL1/SIRT1/ | 23 | FALSE | FALSE |
| robust_down | BP | GO:0050678 | regulation of epithelial cell proliferation | 50/1829 | 252/10880 | 0.113334507101159 | 0.555571603034601 | 0.513200238782205 | GATA2/NUPR1/EGFR/PTCH1/CD109/IRS2/LIMS2/SP1/H | 50 | FALSE | FALSE |
| robust_down | BP | GO:0072331 | signal transduction by p53 class mediator | 32/1829 | 154/10880 | 0.113421565377916 | 0.555571603034601 | 0.513200238782205 | ZNF385A/NUPR1/KDM1A/EP300/SNAI1/NPM1/RPL5/BC | 32 | FALSE | FALSE |
| robust_down | BP | GO:0043124 | negative regulation of canonical NF-kappaB signal trans | 18/1829 | 80/10880 | 0.114336591594085 | 0.559176545655302 | 0.516530245938141 | KLF4/TNIP2/RIPK1/TLE1/TGFBR3/SIRT1/ZC3H12A/NR1 | 18 | FALSE | FALSE |
| robust_down | BP | GO:1901988 | negative regulation of cell cycle phase transition | 39/1829 | 192/10880 | 0.114374554457731 | 0.559176545655302 | 0.516530245938141 | CTDSP2/KLF4/ZFP36L2/ZW10/RBBP8/RAD1/FOXO4/STK | 39 | FALSE | FALSE |

| set | ONTOLOGY | ID | Description | GeneRatio | BgRatio | pvalue | p.adjust | qvalue | geneID | Count | contains_NPPA | contains_NPPB |
|---|---|---|---|---|---|---|---|---|---|---|---|---|
| robust_down | BP | GO:0042177 | negative regulation of protein catabolic process | 22/1829 | 101/10880 | 0.115434248403129 | 0.560128532251976 | 0.517409628084495 | TIMP3/RELA/EGFR/CST3/UBXN1/BAG6/ANXA2/SMAD3/ | 22 | FALSE | FALSE |
| robust_down | BP | GO:0045667 | regulation of osteoblast differentiation | 22/1829 | 101/10880 | 0.115434248403129 | 0.560128532251976 | 0.517409628084495 | JUND/PTCH1/SKI/ID1/CTNNBIP1/ATF4/BMP2/PPP3CA | 22 | FALSE | FALSE |
| robust_down | BP | GO:0030510 | regulation of BMP signaling pathway | 17/1829 | 75/10880 | 0.116171154834065 | 0.560128532251976 | 0.517409628084495 | SKI/HES1/RGMA/NEO1/ACVRL1/LEMD3/MSX1/ENG/PPA | 17 | FALSE | FALSE |
| robust_down | BP | GO:0006684 | sphingomyelin metabolic process | 5/1829 | 16/10880 | 0.11652586582071 | 0.560128532251976 | 0.517409628084495 | SMPD4/PRKCD/SAMD8/SMPD2/SPTLC1 | 5 | FALSE | FALSE |
| robust_down | BP | GO:0007000 | nucleolus organization | 5/1829 | 16/10880 | 0.11652586582071 | 0.560128532251976 | 0.517409628084495 | RRN3/SIRT1/PHF2/BAZ2A/SUV39H1 | 5 | FALSE | FALSE |
| robust_down | BP | GO:0008211 | glucocorticoid metabolic process | 5/1829 | 16/10880 | 0.11652586582071 | 0.560128532251976 | 0.517409628084495 | CACNA1H/BMP2/MECP2/ATP1A1/NR5A2 | 5 | FALSE | FALSE |
| robust_down | BP | GO:0010759 | positive regulation of macrophage chemotaxis | 5/1829 | 16/10880 | 0.11652586582071 | 0.560128532251976 | 0.517409628084495 | CSF1/C3AR1/PTK2/CMKLR1/CCL2 | 5 | FALSE | FALSE |
| robust_down | BP | GO:0010885 | regulation of cholesterol storage | 5/1829 | 16/10880 | 0.11652586582071 | 0.560128532251976 | 0.517409628084495 | APOB/ABCA1/PPARG/CD36/ABCG1 | 5 | FALSE | FALSE |
| robust_down | BP | GO:0031643 | positive regulation of myelination | 5/1829 | 16/10880 | 0.11652586582071 | 0.560128532251976 | 0.517409628084495 | TPPP/TNFRSF1B/PARD3/NRDC/QKI | 5 | FALSE | FALSE |
| robust_down | BP | GO:0032309 | icosanoid secretion | 5/1829 | 16/10880 | 0.11652586582071 | 0.560128532251976 | 0.517409628084495 | ANXA1/PLA2G2A/PLA2G12A/ABCC4/PLA2G5 | 5 | FALSE | FALSE |
| robust_down | BP | GO:0043931 | ossification involved in bone maturation | 5/1829 | 16/10880 | 0.11652586582071 | 0.560128532251976 | 0.517409628084495 | PLXNB1/BMP2/RFLNB/EBP/RHOA | 5 | FALSE | FALSE |
| robust_down | BP | GO:0046514 | ceramide catabolic process | 5/1829 | 16/10880 | 0.11652586582071 | 0.560128532251976 | 0.517409628084495 | ACER3/GLA/PRKCD/ACER2/NEU1 | 5 | FALSE | FALSE |
| robust_down | BP | GO:0048710 | regulation of astrocyte differentiation | 5/1829 | 16/10880 | 0.11652586582071 | 0.560128532251976 | 0.517409628084495 | HES1/BMP2/LDLR/NR1D1/QKI | 5 | FALSE | FALSE |
| robust_down | BP | GO:0060008 | Sertoli cell differentiation | 5/1829 | 16/10880 | 0.11652586582071 | 0.560128532251976 | 0.517409628084495 | HSD17B4/RARA/ABCB1/FLNA/NR5A2 | 5 | FALSE | FALSE |
| robust_down | BP | GO:0060392 | negative regulation of SMAD protein signal transduction | 5/1829 | 16/10880 | 0.11652586582071 | 0.560128532251976 | 0.517409628084495 | SKI/TGFBR3/ENG/PPARG/XBP1 | 5 | FALSE | FALSE |
| robust_down | BP | GO:0070206 | protein trimerization | 5/1829 | 16/10880 | 0.11652586582071 | 0.560128532251976 | 0.517409628084495 | SCARA5/STEAP4/SLC1A5/SIGMAR1/ALOX5AP | 5 | FALSE | FALSE |
| robust_down | BP | GO:0098719 | sodium ion import across plasma membrane | 5/1829 | 16/10880 | 0.11652586582071 | 0.560128532251976 | 0.517409628084495 | SLC9A7/SLC5A6/HCN2/SLC5A1/SLC9A6 | 5 | FALSE | FALSE |
| robust_down | BP | GO:0099637 | neurotransmitter receptor transport | 5/1829 | 16/10880 | 0.11652586582071 | 0.560128532251976 | 0.517409628084495 | ARHGAP44/SLC1A1/RAB8A/RAB11A/STX3 | 5 | FALSE | FALSE |
| robust_down | BP | GO:0002686 | negative regulation of leukocyte migration | 8/1829 | 30/10880 | 0.117795554205695 | 0.563080232673419 | 0.520136213375795 | ADA/APOD/DUSP1/DPP4/MIA3/IL27RA/CCL2/BCR | 8 | FALSE | FALSE |
| robust_down | BP | GO:0009156 | ribonucleoside monophosphate biosynthetic process | 8/1829 | 30/10880 | 0.117795554205695 | 0.563080232673419 | 0.520136213375795 | ADA/RFK/ATIC/GMPS/PRPS2/CMPK1/UCK1/IMPDH1 | 8 | FALSE | FALSE |
| robust_down | BP | GO:0021536 | diencephalon development | 8/1829 | 30/10880 | 0.117795554205695 | 0.563080232673419 | 0.520136213375795 | GATA2/HES1/BMP2/NCOA1/MSX1/NR4A2/OGDH/RBPJ | 8 | FALSE | FALSE |
| robust_down | BP | GO:0045103 | intermediate filament-based process | 8/1829 | 30/10880 | 0.117795554205695 | 0.563080232673419 | 0.520136213375795 | RAF1/PPL/PLEC/CLN8/VPS54/DSP/NDEL1/AGFG2 | 8 | FALSE | FALSE |
| robust_down | BP | GO:1902882 | regulation of response to oxidative stress | 8/1829 | 30/10880 | 0.117795554205695 | 0.563080232673419 | 0.520136213375795 | AIFM2/FBLN5/OXR1/KEAP1/NCOA7/USP25/MCTP1/CD3 | 8 | FALSE | FALSE |
| robust_down | BP | GO:1904407 | positive regulation of nitric oxide metabolic process | 8/1829 | 30/10880 | 0.117795554205695 | 0.563080232673419 | 0.520136213375795 | KLF4/SMAD3/PKD2/NFATC3/PIK3CB/TLR4/TICAM1/CD3 | 8 | FALSE | FALSE |
| robust_down | BP | GO:0050890 | cognition | 40/1829 | 198/10880 | 0.118057854218827 | 0.563811049851358 | 0.520811293866188 | CLSTN2/MUSK/ZNF385A/EGFR/CYFIP1/EP300/EIF4EBP | 40 | FALSE | FALSE |
| robust_down | BP | GO:0045787 | positive regulation of cell cycle | 44/1829 | 220/10880 | 0.118954372497654 | 0.567138471212788 | 0.523884945269332 | GPSM2/NUPR1/EGFR/HES1/PKP4/PBX1/PDGFRB/HCFC1 | 44 | FALSE | FALSE |
| robust_down | BP | GO:0032102 | negative regulation of response to external stimulus | 52/1829 | 264/10880 | 0.118974711310115 | 0.567138471212788 | 0.523884945269332 | SERPING1/KLF4/CD109/THBD/PTPRS/MCOLN1/TEK/ADA | 52 | FALSE | FALSE |
| robust_down | BP | GO:0014013 | regulation of gliogenesis | 15/1829 | 65/10880 | 0.119448499910952 | 0.568870720925266 | 0.525485082787554 | NEGR1/RELA/SKI/HES1/TNFRSF1B/CERS2/BMP2/RHEB/ | 15 | FALSE | FALSE |
| robust_down | BP | GO:2001233 | regulation of apoptotic signaling pathway | 59/1829 | 303/10880 | 0.12039738254226 | 0.571197290564687 | 0.527634213679005 | LTBR/KLF4/MMP2/RELA/ZNF385A/NUPR1/RACK1/KDM1 | 59 | FALSE | FALSE |
| robust_down | BP | GO:0009124 | nucleoside monophosphate biosynthetic process | 9/1829 | 35/10880 | 0.120671616578834 | 0.571197290564687 | 0.527634213679005 | ADA/RFK/ATIC/GMPS/PRPS2/SHMT1/CMPK1/UCK1/IMP | 9 | FALSE | FALSE |
| robust_down | BP | GO:0015807 | L-amino acid transport | 14/1829 | 60/10880 | 0.120795684971704 | 0.571197290564687 | 0.527634213679005 | SLC1A5/SLC7A6/SLC25A13/SLC1A1/CLN8/PSEN1/EPM2A | 14 | FALSE | FALSE |
| robust_down | BP | GO:0033627 | cell adhesion mediated by integrin | 14/1829 | 60/10880 | 0.120795684971704 | 0.571197290564687 | 0.527634213679005 | ICAM1/VCAM1/ADA/MMRN1/ITGB4/PLPP3/EPHA2/ACE | 14 | FALSE | FALSE |
| robust_down | BP | GO:0060993 | kidney morphogenesis | 14/1829 | 60/10880 | 0.120795684971704 | 0.571197290564687 | 0.527634213679005 | ASXL1/PTCH1/CTNNBIP1/HES1/PBX1/LAMA5/LGR4/BMP | 14 | FALSE | FALSE |
| robust_down | BP | GO:0070664 | negative regulation of leukocyte proliferation | 14/1829 | 60/10880 | 0.120795684971704 | 0.571197290564687 | 0.527634213679005 | LRRC32/VSIR/PKN1/DLG5/SLC4A2/CBLB/PLA2G2A/CEBP | 14 | FALSE | FALSE |
| robust_down | BP | GO:0007507 | heart development | 92/1829 | 488/10880 | 0.121395420976811 | 0.571197290564687 | 0.527634213679005 | ASXL1/MMP2/EGFR/SOX18/PTCH1/ADAMTS5/SKI/ID1/ | 92 | FALSE | FALSE |
| robust_down | BP | GO:0071709 | membrane assembly | 13/1829 | 55/10880 | 0.121858615201548 | 0.571197290564687 | 0.527634213679005 | NLGN2/ANKLE2/EMP2/MAFB/ANXA2/UBXN2A/RFTN1/L | 13 | FALSE | FALSE |
| robust_down | BP | GO:0002009 | morphogenesis of an epithelium | 69/1829 | 359/10880 | 0.122032698757656 | 0.571197290564687 | 0.527634213679005 | BRD2/KLF4/MMP2/SPRY2/EGFR/SOX18/PTCH1/SKI/CT | 69 | FALSE | FALSE |
| robust_down | BP | GO:0001825 | blastocyst formation | 10/1829 | 40/10880 | 0.122175118692255 | 0.571197290564687 | 0.527634213679005 | MXI1/ADA/SOX17/WDR74/FURIN/JUNB/SP3/SUPT6H/R[illegible] | 10 | FALSE | FALSE |
| robust_down | BP | GO:0003176 | aortic valve development | 10/1829 | 40/10880 | 0.122175118692255 | 0.571197290564687 | 0.527634213679005 | ADAMTS5/TNFRSF1B/SNAI1/BMP2/TGFBR2/TNFRSF1A/[illegible] | 10 | FALSE | FALSE |
| robust_down | BP | GO:0010634 | positive regulation of epithelial cell migration | 10/1829 | 40/10880 | 0.122175118692255 | 0.571197290564687 | 0.527634213679005 | IRS2/CTSH/TGFBR2/RAB11A/PTK2/PRKCE/EPB41L4B/HA | 10 | FALSE | FALSE |
| robust_down | BP | GO:0034405 | response to fluid shear stress | 10/1829 | 40/10880 | 0.122175118692255 | 0.571197290564687 | 0.527634213679005 | KLF4/MMP2/PKD2/PLEC/ABCA1/PDPK1/PTK2/XBP1/PKD | 10 | FALSE | FALSE |
| robust_down | BP | GO:0060675 | ureteric bud morphogenesis | 10/1829 | 40/10880 | 0.122175118692255 | 0.571197290564687 | 0.527634213679005 | PTCH1/CTNNBIP1/HES1/PBX1/LAMA5/LGR4/BMP2/HS3 | 10 | FALSE | FALSE |
| robust_down | BP | GO:0062237 | protein localization to postsynapse | 10/1829 | 40/10880 | 0.122175118692255 | 0.571197290564687 | 0.527634213679005 | GPSM2/ARHGAP44/EPB41L3/RAB8A/OLFM1/RAB11A/ST | 10 | FALSE | FALSE |
| robust_down | BP | GO:0071320 | cellular response to cAMP | 10/1829 | 40/10880 | 0.122175118692255 | 0.571197290564687 | 0.527634213679005 | KDM1A/CRTC2/AKAP9/PKD2/ITPR2/EZR/HCN2/RAP1B/R | 10 | FALSE | FALSE |
| robust_down | BP | GO:0030225 | macrophage differentiation | 12/1829 | 50/10880 | 0.12254044982036 | 0.571197290564687 | 0.527634213679005 | GATA2/RIPK1/CSF1/NPM1/SIRT1/NAGLU/IL1RL1/VPS13A | 12 | FALSE | FALSE |
| robust_down | BP | GO:0046854 | phosphatidylinositol phosphate biosynthetic process | 12/1829 | 50/10880 | 0.12254044982036 | 0.571197290564687 | 0.527634213679005 | IP6K1/INPP1/IMPA2/PIP4K2C/PIK3R4/PI4KB/PI4K2B/PI | 12 | FALSE | FALSE |
| robust_down | BP | GO:0061333 | renal tubule morphogenesis | 12/1829 | 50/10880 | 0.12254044982036 | 0.571197290564687 | 0.527634213679005 | PTCH1/CTNNBIP1/HES1/PBX1/LAMA5/LGR4/BMP2/HS3 | 12 | FALSE | FALSE |
| robust_down | BP | GO:0007272 | ensheathment of neurons | 26/1829 | 123/10880 | 0.122634121189749 | 0.571197290564687 | 0.527634213679005 | PMP22/SKI/LPAR1/PLLP/TPPP/TNFRSF1B/EIF2B5/RARA | 26 | FALSE | FALSE |
| robust_down | BP | GO:0008366 | axon ensheathment | 26/1829 | 123/10880 | 0.122634121189749 | 0.571197290564687 | 0.527634213679005 | PMP22/SKI/LPAR1/PLLP/TPPP/TNFRSF1B/EIF2B5/RARA | 26 | FALSE | FALSE |
| robust_down | BP | GO:1905897 | regulation of response to endoplasmic reticulum stress | 19/1829 | 86/10880 | 0.122681909475954 | 0.571197290564687 | 0.527634213679005 | NUPR1/RACK1/UBXN1/BAG6/SIRT1/CREBRF/AKT3/USP2 | 19 | FALSE | FALSE |
| robust_down | BP | GO:0007020 | microtubule nucleation | 11/1829 | 45/10880 | 0.122708208937533 | 0.571197290564687 | 0.527634213679005 | SSNA1/TPPP/AKAP9/MECP2/NEDD1/PCNT/TUBG1/HAUS | 11 | FALSE | FALSE |
| robust_down | BP | GO:0045646 | regulation of erythrocyte differentiation | 11/1829 | 45/10880 | 0.122708208937533 | 0.571197290564687 | 0.527634213679005 | GATA2/KLF13/MAFB/GLUL/ACVR1B/ZFP36/SENP1/FOX | 11 | FALSE | FALSE |
| robust_down | BP | GO:0098900 | regulation of action potential | 11/1829 | 45/10880 | 0.122708208937533 | 0.571197290564687 | 0.527634213679005 | JUP/AKAP9/ATP2A2/DSG2/FMR1/FLNA/KCNB1/DSP/TM | 11 | FALSE | FALSE |
| robust_down | BP | GO:0051656 | establishment of organelle localization | 60/1829 | 309/10880 | 0.122823484948661 | 0.571217886227843 | 0.52765323858811 | CADPS2/GATA2/ARHGAP21/GPSM2/SYNE3/SPRY2/MYO | 60 | FALSE | FALSE |
| robust_down | BP | GO:0015833 | peptide transport | 36/1829 | 177/10880 | 0.123440310112025 | 0.573568907130084 | 0.529824955936192 | SREBF1/IRS1/NLGN2/IRS2/PIM3/DOC2B/JAGN1/RPH3A | 36 | FALSE | FALSE |
| robust_down | BP | GO:0051495 | positive regulation of cytoskeleton organization | 31/1829 | 150/10880 | 0.124021316561904 | 0.575749409228371 | 0.531839159310507 | GSN/GPSM2/WASF2/CDC42EP2/CYFIP1/LPAR1/BAIAP2 | 31 | FALSE | FALSE |
| robust_down | BP | GO:0032956 | regulation of actin cytoskeleton organization | 54/1829 | 276/10880 | 0.124443862662326 | 0.576740879869836 | 0.532755014201517 | GSN/WASF2/EPS8/CDC42EP2/CYFIP1/CORO2B/LPAR1/ | 54 | FALSE | FALSE |
| robust_down | BP | GO:0002363 | alpha-beta T cell lineage commitment | 6/1829 | 21/10880 | 0.127147505361909 | 0.576740879869836 | 0.532755014201517 | BRD2/STAT6/EP300/BRD4/SOCS3/RHOA | 6 | FALSE | FALSE |
| robust_down | BP | GO:0046039 | GTP metabolic process | 6/1829 | 21/10880 | 0.127147505361909 | 0.576740879869836 | 0.532755014201517 | AK3/GNAI3/EFL1/RHOQ/GTPBP1/IMPDH1 | 6 | FALSE | FALSE |
| robust_down | BP | GO:0051497 | negative regulation of stress fiber assembly | 6/1829 | 21/10880 | 0.127147505361909 | 0.576740879869836 | 0.532755014201517 | WASF2/CORO2B/ARHGAP6/INPP5K/PPFIA1/MET | 6 | FALSE | FALSE |
| robust_down | BP | GO:0051904 | pigment granule transport | 6/1829 | 21/10880 | 0.127147505361909 | 0.576740879869836 | 0.532755014201517 | MYO7A/MLPH/BBS7/RAB11A/DCTN2/MYO5A | 6 | FALSE | FALSE |
| robust_down | BP | GO:0051905 | establishment of pigment granule localization | 6/1829 | 21/10880 | 0.127147505361909 | 0.576740879869836 | 0.532755014201517 | MYO7A/MLPH/BBS7/RAB11A/DCTN2/MYO5A | 6 | FALSE | FALSE |

| set | ONTOLOGY | ID | Description | GeneRatio | BgRatio | pvalue | p.adjust | qvalue | geneID | Count | contains_NPPA | contains_NPPB |
|---|---|---|---|---|---|---|---|---|---|---|---|---|
| robust_down | BP | GO:0060586 | multicellular organismal-level iron ion homeostasis | 6/1829 | 21/10880 | 0.127147505361909 | 0.576740879869836 | 0.532755014201517 | EPAS1/NEO1/HYAL2/NAGLU/SLC11A2/FBXL5 | 6 | FALSE | FALSE |
| robust_down | BP | GO:0065005 | protein-lipid complex assembly | 6/1829 | 21/10880 | 0.127147505361909 | 0.576740879869836 | 0.532755014201517 | APOB/SOAT1/ABCA1/PCDHGA3/SNX9/LPCAT3 | 6 | FALSE | FALSE |
| robust_down | BP | GO:0150105 | protein localization to cell-cell junction | 6/1829 | 21/10880 | 0.127147505361909 | 0.576740879869836 | 0.532755014201517 | DLG5/DSG2/ACTB/ABCB1/FLNA/DSP | 6 | FALSE | FALSE |
| robust_down | BP | GO:0010001 | glial cell differentiation | 37/1829 | 183/10880 | 0.127494196837777 | 0.576740879869836 | 0.532755014201517 | RELA/SKI/HES1/LPAR1/TPPP/TNFRSF1B/EIF2B5/BMP2/ | 37 | FALSE | FALSE |
| robust_down | BP | GO:0001921 | positive regulation of receptor recycling | 4/1829 | 12/10880 | 0.128152204046373 | 0.576740879869836 | 0.532755014201517 | ANXA2/PSEN1/ECE1/EPS15 | 4 | FALSE | FALSE |
| robust_down | BP | GO:0002756 | MyD88-independent toll-like receptor signaling pathway | 4/1829 | 12/10880 | 0.128152204046373 | 0.576740879869836 | 0.532755014201517 | PRKCE/TLR4/RAB11FIP2/TICAM1 | 4 | FALSE | FALSE |
| robust_down | BP | GO:0002903 | negative regulation of B cell apoptotic process | 4/1829 | 12/10880 | 0.128152204046373 | 0.576740879869836 | 0.532755014201517 | IRS2/ADA/BCL10/BCL6 | 4 | FALSE | FALSE |
| robust_down | BP | GO:0007141 | male meiosis I | 4/1829 | 12/10880 | 0.128152204046373 | 0.576740879869836 | 0.532755014201517 | FOXJ2/SLC2A8/UBR2/TDRD9 | 4 | FALSE | FALSE |
| robust_down | BP | GO:0010587 | miRNA catabolic process | 4/1829 | 12/10880 | 0.128152204046373 | 0.576740879869836 | 0.532755014201517 | SND1/DIS3L2/ZC3H12A/QKI | 4 | FALSE | FALSE |
| robust_down | BP | GO:0010642 | negative regulation of platelet-derived growth factor re | 4/1829 | 12/10880 | 0.128152204046373 | 0.576740879869836 | 0.532755014201517 | PHF14/APOD/HGS/PTPN12 | 4 | FALSE | FALSE |
| robust_down | BP | GO:0010713 | negative regulation of collagen metabolic process | 4/1829 | 12/10880 | 0.128152204046373 | 0.576740879869836 | 0.532755014201517 | CST3/KLF15/ERRFI1/GOT1 | 4 | FALSE | FALSE |
| robust_down | BP | GO:0030449 | regulation of complement activation | 4/1829 | 12/10880 | 0.128152204046373 | 0.576740879869836 | 0.532755014201517 | SERPING1/C3/CD55/CFH | 4 | FALSE | FALSE |
| robust_down | BP | GO:0036005 | response to macrophage colony-stimulating factor | 4/1829 | 12/10880 | 0.128152204046373 | 0.576740879869836 | 0.532755014201517 | CSF1/PDE1B/TLR4/ALPL | 4 | FALSE | FALSE |
| robust_down | BP | GO:0043011 | myeloid dendritic cell differentiation | 4/1829 | 12/10880 | 0.128152204046373 | 0.576740879869836 | 0.532755014201517 | LTBR/TGFBR2/PSEN1/RBPJ | 4 | FALSE | FALSE |
| robust_down | BP | GO:0043031 | negative regulation of macrophage activation | 4/1829 | 12/10880 | 0.128152204046373 | 0.576740879869836 | 0.532755014201517 | ZC3H12A/LDLR/ADGRF5/NR1D1 | 4 | FALSE | FALSE |
| robust_down | BP | GO:0046321 | positive regulation of fatty acid oxidation | 4/1829 | 12/10880 | 0.128152204046373 | 0.576740879869836 | 0.532755014201517 | IRS1/IRS2/CPT1A/MLYCD | 4 | FALSE | FALSE |
| robust_down | BP | GO:0046655 | folic acid metabolic process | 4/1829 | 12/10880 | 0.128152204046373 | 0.576740879869836 | 0.532755014201517 | SHMT1/SLC25A32/MTHFD1/FPGS | 4 | FALSE | FALSE |
| robust_down | BP | GO:0051132 | NK T cell activation | 4/1829 | 12/10880 | 0.128152204046373 | 0.576740879869836 | 0.532755014201517 | ELF4/BAG6/TLR4/ZBTB7B | 4 | FALSE | FALSE |
| robust_down | BP | GO:0060009 | Sertoli cell development | 4/1829 | 12/10880 | 0.128152204046373 | 0.576740879869836 | 0.532755014201517 | HSD17B4/ABCB1/FLNA/NR5A2 | 4 | FALSE | FALSE |
| robust_down | BP | GO:0070166 | enamel mineralization | 4/1829 | 12/10880 | 0.128152204046373 | 0.576740879869836 | 0.532755014201517 | SLC4A2/NECTIN1/FAM20C/FAM20A | 4 | FALSE | FALSE |
| robust_down | BP | GO:0070571 | negative regulation of neuron projection regeneration | 4/1829 | 12/10880 | 0.128152204046373 | 0.576740879869836 | 0.532755014201517 | PTPRS/CERS2/RGMA/NEO1 | 4 | FALSE | FALSE |
| robust_down | BP | GO:0072273 | metanephric nephron morphogenesis | 4/1829 | 12/10880 | 0.128152204046373 | 0.576740879869836 | 0.532755014201517 | HES1/LGR4/PKD2/PKD1 | 4 | FALSE | FALSE |
| robust_down | BP | GO:0098743 | cell aggregation | 4/1829 | 12/10880 | 0.128152204046373 | 0.576740879869836 | 0.532755014201517 | THRA/SOX5/PKD1/MGP | 4 | FALSE | FALSE |
| robust_down | BP | GO:0098911 | regulation of ventricular cardiac muscle cell action poten | 4/1829 | 12/10880 | 0.128152204046373 | 0.576740879869836 | 0.532755014201517 | JUP/DSG2/DSP/RYR2 | 4 | FALSE | FALSE |
| robust_down | BP | GO:0098969 | neurotransmitter receptor transport to postsynaptic m | 4/1829 | 12/10880 | 0.128152204046373 | 0.576740879869836 | 0.532755014201517 | ARHGAP44/RAB8A/RAB11A/STX3 | 4 | FALSE | FALSE |
| robust_down | BP | GO:0099188 | postsynaptic cytoskeleton organization | 4/1829 | 12/10880 | 0.128152204046373 | 0.576740879869836 | 0.532755014201517 | WASF2/DBNL/ACTB/EZR | 4 | FALSE | FALSE |
| robust_down | BP | GO:0110025 | DNA strand resection involved in replication fork proces | 4/1829 | 12/10880 | 0.128152204046373 | 0.576740879869836 | 0.532755014201517 | RBBP8/SAMHD1/TP53BP1/RAD50 | 4 | FALSE | FALSE |
| robust_down | BP | GO:1903898 | negative regulation of PERK-mediated unfolded protein | 4/1829 | 12/10880 | 0.128152204046373 | 0.576740879869836 | 0.532755014201517 | AKT3/NCK1/NCK2/ATAD3A | 4 | FALSE | FALSE |
| robust_down | BP | GO:2000105 | positive regulation of DNA-templated DNA replication | 4/1829 | 12/10880 | 0.128152204046373 | 0.576740879869836 | 0.532755014201517 | CDK2/ENDOG/INO80/E2F8 | 4 | FALSE | FALSE |
| robust_down | BP | GO:0002253 | activation of immune response | 80/1829 | 422/10880 | 0.128614028517081 | 0.578314213742164 | 0.534208355795206 | SERPING1/PEPD/RELA/MALT1/C3/PTPRS/CREBBP/BIRC | 80 | FALSE | FALSE |
| robust_down | BP | GO:0051897 | positive regulation of phosphatidylinositol 3-kinase/prot | 32/1829 | 156/10880 | 0.128761226427104 | 0.578471316284977 | 0.534353476715795 | DCN/IRS1/SPRY2/EGFR/AXL/IRS2/PLXNB1/EP300/TEK | 32 | FALSE | FALSE |
| robust_down | BP | GO:0060627 | regulation of vesicle-mediated transport | 75/1829 | 394/10880 | 0.129065351094638 | 0.579332538493613 | 0.535149016733863 | CADPS2/GATA2/GAS1/RACK1/AXL/C3/CNST/LPAR1/DOC | 75 | FALSE | FALSE |
| robust_down | BP | GO:0051262 | protein tetramerization | 16/1829 | 71/10880 | 0.129657901999922 | 0.581485786775978 | 0.537138044838668 | MCOLN1/ACACB/CRTC2/KCNJ12/SHMT1/PKD2/TRPM7/ | 16 | FALSE | FALSE |
| robust_down | BP | GO:0042325 | regulation of phosphorylation | 63/1829 | 327/10880 | 0.129908474273188 | 0.582102928634554 | 0.537708119600325 | GPRC5A/MUSK/RACK1/SPRY2/EGFR/PTPN13/SASH1/HES | 63 | FALSE | FALSE |
| robust_down | BP | GO:0010563 | negative regulation of phosphorus metabolic process | 29/1829 | 140/10880 | 0.130460416582518 | 0.5830550968341 | 0.538587669499382 | PID1/GPRC5A/NUPR1/PTPN13/ANKLE2/NPM1/DEPTOR/ | 29 | FALSE | FALSE |
| robust_down | BP | GO:0045936 | negative regulation of phosphate metabolic process | 29/1829 | 140/10880 | 0.130460416582518 | 0.5830550968341 | 0.538587669499382 | PID1/GPRC5A/NUPR1/PTPN13/ANKLE2/NPM1/DEPTOR/ | 29 | FALSE | FALSE |
| robust_down | BP | GO:0061025 | membrane fusion | 29/1829 | 140/10880 | 0.130460416582518 | 0.5830550968341 | 0.538587669499382 | TOM1/STX5/ATL3/DOC2B/RPH3AL/NAPA/STX8/ANKRD2 | 29 | FALSE | FALSE |
| robust_down | BP | GO:0008630 | intrinsic apoptotic signaling pathway in response to DN | 20/1829 | 92/10880 | 0.130618900707119 | 0.58325753495995 | 0.538774668427976 | ZNF385A/NUPR1/KDM1A/EP300/MSH6/TNFRSF1B/SNAI | 20 | FALSE | FALSE |
| robust_down | BP | GO:0010638 | positive regulation of organelle organization | 76/1829 | 400/10880 | 0.130989072123562 | 0.584404059439578 | 0.539833751781951 | GSN/DCN/KLF4/GPSM2/SNX30/WASF2/CDC42EP2/CYFI | 76 | FALSE | FALSE |
| robust_down | BP | GO:0050804 | modulation of chemical synaptic transmission | 59/1829 | 305/10880 | 0.13157631556975 | 0.586516223296644 | 0.541784828816617 | CLSTN2/NLGN2/CYFIP1/CALHM2/PTPRS/AKAP12/EIF4E | 59 | FALSE | FALSE |
| robust_down | BP | GO:0033273 | response to vitamin | 15/1829 | 66/10880 | 0.131808064876648 | 0.586746833065566 | 0.541997850842634 | RELA/RXRA/RARA/NFKBIZ/NCOA3/GPRIN3/MTHFR/ABC | 15 | FALSE | FALSE |
| robust_down | BP | GO:1901873 | regulation of post-translational protein modification | 42/1829 | 211/10880 | 0.132032116047429 | 0.586746833065566 | 0.541997850842634 | RELA/SPRY2/KDM1A/RPS2/MALT1/SASH1/BIRC2/BIRC | 42 | FALSE | FALSE |
| robust_down | BP | GO:1901888 | regulation of cell junction assembly | 42/1829 | 211/10880 | 0.132032116047429 | 0.586746833065566 | 0.541997850842634 | CLSTN2/NEGR1/MUSK/NLGN2/PTPN13/PTPRS/TEK/ARH | 42 | FALSE | FALSE |
| robust_down | BP | GO:0098727 | maintenance of cell number | 31/1829 | 151/10880 | 0.132114061586466 | 0.586746833065566 | 0.541997850842634 | GATA2/KLF4/ZFP36L2/KLF10/SKI/HES1/ING1/NCOA3/F | 31 | FALSE | FALSE |
| robust_down | BP | GO:0019220 | regulation of phosphate metabolic process | 82/1829 | 434/10880 | 0.132197374963928 | 0.586746833065566 | 0.541997850842634 | PID1/PTH1R/GPRC5A/MUSK/NUPR1/RACK1/SPRY2/EGF | 82 | FALSE | FALSE |
| robust_down | BP | GO:0032878 | regulation of establishment or maintenance of cell polar | 7/1829 | 26/10880 | 0.133263273419401 | 0.587429981120765 | 0.542628897755646 | GSN/RACK1/TEK/SHTN1/ABL2/FLOT2/RAP1B | 7 | FALSE | FALSE |
| robust_down | BP | GO:0048806 | genitalia development | 7/1829 | 26/10880 | 0.133263273419401 | 0.587429981120765 | 0.542628897755646 | AXL/LGR4/PDGFRA/TBX3/NPR2/DHCR24/PKD1 | 7 | FALSE | FALSE |
| robust_down | BP | GO:0060603 | mammary gland duct morphogenesis | 7/1829 | 26/10880 | 0.133263273419401 | 0.587429981120765 | 0.542628897755646 | PTCH1/CSF1/AREG/TBX3/EPHA2/NTN1/KDM5B | 7 | FALSE | FALSE |
| robust_down | BP | GO:0098884 | postsynaptic neurotransmitter receptor internalization | 7/1829 | 26/10880 | 0.133263273419401 | 0.587429981120765 | 0.542628897755646 | AP2A2/LPAR1/VAC14/RNF220/CBLB/EPS15/AP2A1 | 7 | FALSE | FALSE |
| robust_down | BP | GO:0099590 | neurotransmitter receptor internalization | 7/1829 | 26/10880 | 0.133263273419401 | 0.587429981120765 | 0.542628897755646 | AP2A2/LPAR1/VAC14/RNF220/CBLB/EPS15/AP2A1 | 7 | FALSE | FALSE |
| robust_down | BP | GO:0140239 | postsynaptic endocytosis | 7/1829 | 26/10880 | 0.133263273419401 | 0.587429981120765 | 0.542628897755646 | AP2A2/LPAR1/VAC14/RNF220/CBLB/EPS15/AP2A1 | 7 | FALSE | FALSE |
| robust_down | BP | GO:1900746 | regulation of vascular endothelial growth factor signali | 7/1829 | 26/10880 | 0.133263273419401 | 0.587429981120765 | 0.542628897755646 | DCN/SPRY2/JCAD/CD63/PIK3CB/ITGA5/ADGRG1 | 7 | FALSE | FALSE |
| robust_down | BP | GO:2000352 | negative regulation of endothelial cell apoptotic process | 7/1829 | 26/10880 | 0.133263273419401 | 0.587429981120765 | 0.542628897755646 | GATA2/ID1/ICAM1/TEK/TNIP2/FUT1/PDPK1 | 7 | FALSE | FALSE |
| robust_down | BP | GO:0007219 | Notch signaling pathway | 28/1829 | 135/10880 | 0.133823799439742 | 0.589396614113669 | 0.544445543019806 | GATA2/TM2D3/MAML2/HES1/MAML1/TSPAN14/SNAI1/ | 28 | FALSE | FALSE |
| robust_down | BP | GO:0007276 | gamete generation | 83/1829 | 440/10880 | 0.133961883819469 | 0.589500928541182 | 0.544541901776834 | BRD2/PHC2/MMP2/TTLL5/SPATA6/AXL/CNTLN/PTCH1/A | 83 | FALSE | FALSE |
| robust_down | BP | GO:0006403 | RNA localization | 37/1829 | 184/10880 | 0.134921089885298 | 0.592256886774148 | 0.547087673402861 | ZNF385A/POM121/AHCTF1/NUP205/NUP214/HNRNPA2 | 37 | FALSE | FALSE |
| robust_down | BP | GO:0032479 | regulation of type I interferon production | 22/1829 | 103/10880 | 0.134932968188017 | 0.592256886774148 | 0.547087673402861 | MORC3/PTPRS/GPATCH3/UFD1/UAP1/POLA1/RNF125/ | 22 | FALSE | FALSE |
| robust_down | BP | GO:0032606 | type I interferon production | 22/1829 | 103/10880 | 0.134932968188017 | 0.592256886774148 | 0.547087673402861 | MORC3/PTPRS/GPATCH3/UFD1/UAP1/POLA1/RNF125/ | 22 | FALSE | FALSE |
| robust_down | BP | GO:0008344 | adult locomotory behavior | 13/1829 | 56/10880 | 0.135577726725699 | 0.593180436161006 | 0.547940787138829 | EPS8/NLGN2/OXR1/NPC1/MECP2/NTAN1/NR4A2/CHL1/ | 13 | FALSE | FALSE |
| robust_down | BP | GO:0097352 | autophagosome maturation | 13/1829 | 56/10880 | 0.135577726725699 | 0.593180436161006 | 0.547940787138829 | TOM1/MCOLN1/TBC1D25/PIK3R4/TMEM39A/ATP2A2/S | 13 | FALSE | FALSE |
| robust_down | BP | GO:1901264 | carbohydrate derivative transport | 13/1829 | 56/10880 | 0.135577726725699 | 0.593180436161006 | 0.547940787138829 | CALHM2/PLTP/SLC25A4/LRRC8A/ABCB1/LRRC8C/SLC25A | 13 | FALSE | FALSE |
| robust_down | BP | GO:0007015 | actin filament organization | 68/1829 | 356/10880 | 0.135603833455786 | 0.593180436161006 | 0.547940787138829 | GSN/WASF2/EPS8/CDC42EP2/CYFIP1/MYO7A/CORO2B/ | 68 | FALSE | FALSE |

| set | ONTOLOGY | ID | Description | GeneRatio | BgRatio | pvalue | p.adjust | qvalue | geneID | Count | contains_NPPA | contains_NPPB |
|---|---|---|---|---|---|---|---|---|---|---|---|---|
| robust_down | BP | GO:0051348 | negative regulation of transferase activity | 18/1829 | 82/10880 | 0.136363733234636 | 0.595511270036384 | 0.55009385704894 | GPRC5A/NPM1/RPL5/DEPTOR/DUSP1/ZFYVE28/ZFP36/ | 18 | FALSE | FALSE |
| robust_down | BP | GO:0009988 | cell-cell recognition | 8/1829 | 31/10880 | 0.136620823391794 | 0.595511270036384 | 0.55009385704894 | FOLR2/NCK2/CD9/TCP1/CD2AP/CCT7/GIT1/VDAC2 | 8 | FALSE | FALSE |
| robust_down | BP | GO:0071498 | cellular response to fluid shear stress | 8/1829 | 31/10880 | 0.136620823391794 | 0.595511270036384 | 0.55009385704894 | KLF4/MMP2/PKD2/PLEC/PDPK1/PTK2/XBP1/HAS2 | 8 | FALSE | FALSE |
| robust_down | BP | GO:1905521 | regulation of macrophage migration | 8/1829 | 31/10880 | 0.136620823391794 | 0.595511270036384 | 0.55009385704894 | CSF1/MMP14/CD9/C3AR1/PTK2/CMKLR1/CCL2/BCR | 8 | FALSE | FALSE |
| robust_down | BP | GO:0006984 | ER-nucleus signaling pathway | 12/1829 | 51/10880 | 0.13704997416108 | 0.595511270036384 | 0.55009385704894 | SREBF1/ATF4/ATP2A2/MBTPS1/AKT3/NCK1/NCK2/XBP1 | 12 | FALSE | FALSE |
| robust_down | BP | GO:0099177 | regulation of trans-synaptic signaling | 59/1829 | 306/10880 | 0.137405071403604 | 0.595511270036384 | 0.55009385704894 | CLSTN2/NLGN2/CYFIP1/CALHM2/PTPRS/AKAP12/EIF4E | 59 | FALSE | FALSE |
| robust_down | BP | GO:0010596 | negative regulation of endothelial cell migration | 11/1829 | 46/10880 | 0.138101024940012 | 0.595511270036384 | 0.55009385704894 | DCN/KLF4/JUP/SERPINF1/MMRN2/MMRN1/ACVRL1/ME | 11 | FALSE | FALSE |
| robust_down | BP | GO:0043405 | regulation of MAP kinase activity | 11/1829 | 46/10880 | 0.138101024940012 | 0.595511270036384 | 0.55009385704894 | SASH1/PDGFRB/HGS/DUSP1/MAP3K4/PDGFB/TRIB2/AID | 11 | FALSE | FALSE |
| robust_down | BP | GO:0045428 | regulation of nitric oxide biosynthetic process | 11/1829 | 46/10880 | 0.138101024940012 | 0.595511270036384 | 0.55009385704894 | KLF4/RAC1/GLA/ZC3H12A/SMAD3/PKD2/NFATC3/PIK3C | 11 | FALSE | FALSE |
| robust_down | BP | GO:0051055 | negative regulation of lipid biosynthetic process | 11/1829 | 46/10880 | 0.138101024940012 | 0.595511270036384 | 0.55009385704894 | SNAI1/BMP2/ACADVL/WDTC1/SIRT1/TMX1/ORMDL2/PD | 11 | FALSE | FALSE |
| robust_down | BP | GO:0050729 | positive regulation of inflammatory response | 21/1829 | 98/10880 | 0.138171943000613 | 0.595511270036384 | 0.55009385704894 | NUPR1/C3/RIPK1/GPR4/NFKBIZ/AGTR1/MAP3K8/LDLR/[illegible] | 21 | FALSE | FALSE |
| robust_down | BP | GO:1901796 | regulation of signal transduction by p53 class mediator | 21/1829 | 98/10880 | 0.138171943000613 | 0.595511270036384 | 0.55009385704894 | ZNF385A/KDM1A/EP300/SNAI1/NPM1/RPL5/RRN3/USP[illegible] | 21 | FALSE | FALSE |
| robust_down | BP | GO:0051489 | regulation of filopodium assembly | 9/1829 | 36/10880 | 0.138193255042648 | 0.595511270036384 | 0.55009385704894 | PALM/DAAM2/PRKCD/ARHGAP44/FMR1/FNBP1L/DOCK | 9 | FALSE | FALSE |
| robust_down | BP | GO:0060443 | mammary gland morphogenesis | 9/1829 | 36/10880 | 0.138193255042648 | 0.595511270036384 | 0.55009385704894 | STAT6/PTCH1/CSF1/AREG/TBX3/TGFBR2/EPHA2/NTN1/ | 9 | FALSE | FALSE |
| robust_down | BP | GO:0090049 | regulation of cell migration involved in sprouting angiog | 9/1829 | 36/10880 | 0.138193255042648 | 0.595511270036384 | 0.55009385704894 | GATA2/KLF4/TGFBR3/MMRN2/ANXA1/MMRN1/AKT3/J | 9 | FALSE | FALSE |
| robust_down | BP | GO:1900026 | positive regulation of substrate adhesion-dependent cell | 9/1829 | 36/10880 | 0.138193255042648 | 0.595511270036384 | 0.55009385704894 | LIMS2/RAC1/GSK3A/FLNA/TRIOBP/MYADM/TESK1/HAS2 | 9 | FALSE | FALSE |
| robust_down | BP | GO:0038127 | ERBB signaling pathway | 24/1829 | 114/10880 | 0.138278463655624 | 0.595511270036384 | 0.55009385704894 | GPRC5A/SPRY2/EGFR/AREG/ZFYVE28/ABL2/RAF1/NPR2/ | 24 | FALSE | FALSE |
| robust_down | BP | GO:0022617 | extracellular matrix disassembly | 10/1829 | 41/10880 | 0.138563557689428 | 0.595511270036384 | 0.55009385704894 | TIMP3/MMP2/ADAMTS5/ADAM15/CST3/MMP14/DPP4/ | 10 | FALSE | FALSE |
| robust_down | BP | GO:0045685 | regulation of glial cell differentiation | 10/1829 | 41/10880 | 0.138563557689428 | 0.595511270036384 | 0.55009385704894 | RELA/HES1/TNFRSF1B/BMP2/RHEB/DAAM2/LDLR/NR1D | 10 | FALSE | FALSE |
| robust_down | BP | GO:0097035 | regulation of membrane lipid distribution | 10/1829 | 41/10880 | 0.138563557689428 | 0.595511270036384 | 0.55009385704894 | ATP11C/TMEM63B/ATP10A/ABCB1/ABCA1/ATP8B2/ATP | 10 | FALSE | FALSE |
| robust_down | BP | GO:1903409 | reactive oxygen species biosynthetic process | 10/1829 | 41/10880 | 0.138563557689428 | 0.595511270036384 | 0.55009385704894 | HVCN1/SLC25A33/FOXO3/NOX4/ABCB7/CYBB/TLR4/AC | 10 | FALSE | FALSE |
| robust_down | BP | GO:0010948 | negative regulation of cell cycle process | 44/1829 | 223/10880 | 0.138933480259095 | 0.596603519812596 | 0.551102805027742 | CTDSP2/KLF4/ZFP36L2/ZW10/RBBP8/RAD1/FOXO4/STK | 44 | FALSE | FALSE |
| robust_down | BP | GO:0022406 | membrane docking | 17/1829 | 77/10880 | 0.139233900138427 | 0.597340930692997 | 0.551783976343618 | STX5/ICAM1/VCAM1/UNC13B/STX8/ATP2A2/EZR/RAB8A | 17 | FALSE | FALSE |
| robust_down | BP | GO:0051640 | organelle localization | 89/1829 | 475/10880 | 0.139337046127107 | 0.597340930692997 | 0.551783976343618 | CADPS2/GATA2/ARHGAP21/GPSM2/SYNE3/SPRY2/NLGN | 89 | FALSE | FALSE |
| robust_down | BP | GO:0097193 | intrinsic apoptotic signaling pathway | 51/1829 | 262/10880 | 0.14064735361951 | 0.60245703508008 | 0.556509894620838 | MMP2/ZNF385A/NUPR1/RACK1/KDM1A/EP300/ATF4/M | 51 | FALSE | FALSE |
| robust_down | BP | GO:0001934 | positive regulation of protein phosphorylation | 33/1829 | 163/10880 | 0.141520311117587 | 0.605521473078826 | 0.559340619416886 | MUSK/RACK1/SPRY2/EGFR/SASH1/HES1/C3/RIPK1/PDG | 33 | FALSE | FALSE |
| robust_down | BP | GO:2000146 | negative regulation of cell motility | 47/1829 | 240/10880 | 0.141833497491434 | 0.605521473078826 | 0.559340619416886 | DCN/KLF4/JUP/ADAM15/ING1/ADA/PTPN23/TGFBR3/S | 47 | FALSE | FALSE |
| robust_down | BP | GO:0031669 | cellular response to nutrient levels | 45/1829 | 229/10880 | 0.142275967029037 | 0.605521473078826 | 0.559340619416886 | CADPS2/SREBF1/KLF10/SP1/RIPOR1/WRN/CREBBP/RXR | 45 | FALSE | FALSE |
| robust_down | BP | GO:0002295 | T-helper cell lineage commitment | 5/1829 | 17/10880 | 0.14336041085895 | 0.605521473078826 | 0.559340619416886 | BRD2/STAT6/EP300/BRD4/SOCS3 | 5 | FALSE | FALSE |
| robust_down | BP | GO:0003071 | renal system process involved in regulation of systemic a | 5/1829 | 17/10880 | 0.14336041085895 | 0.605521473078826 | 0.559340619416886 | CORO2B/EMP2/AGTR1/PDGFB/RHOA | 5 | FALSE | FALSE |
| robust_down | BP | GO:0008298 | intracellular mRNA localization | 5/1829 | 17/10880 | 0.14336041085895 | 0.605521473078826 | 0.559340619416886 | ZNF385A/METTL1/ZFP36/KIF5C/QKI | 5 | FALSE | FALSE |
| robust_down | BP | GO:0035137 | hindlimb morphogenesis | 5/1829 | 17/10880 | 0.14336041085895 | 0.605521473078826 | 0.559340619416886 | PTCH1/TBX3/MSX1/OSR1/LARGE1 | 5 | FALSE | FALSE |
| robust_down | BP | GO:0043923 | host-mediated activation of viral transcription | 5/1829 | 17/10880 | 0.14336041085895 | 0.605521473078826 | 0.559340619416886 | SP1/EP300/TAF11/CHD1/RRP1B | 5 | FALSE | FALSE |
| robust_down | BP | GO:0061318 | renal filtration cell differentiation | 5/1829 | 17/10880 | 0.14336041085895 | 0.605521473078826 | 0.559340619416886 | ASXL1/KLF15/CD2AP/MYO1E/IQGAP1 | 5 | FALSE | FALSE |
| robust_down | BP | GO:0071459 | protein localization to chromosome, centromeric region | 5/1829 | 17/10880 | 0.14336041085895 | 0.605521473078826 | 0.559340619416886 | ZW10/IK/CTCF/CENPQ/CHAMP1 | 5 | FALSE | FALSE |
| robust_down | BP | GO:0072112 | podocyte differentiation | 5/1829 | 17/10880 | 0.14336041085895 | 0.605521473078826 | 0.559340619416886 | ASXL1/KLF15/CD2AP/MYO1E/IQGAP1 | 5 | FALSE | FALSE |
| robust_down | BP | GO:0072311 | glomerular epithelial cell differentiation | 5/1829 | 17/10880 | 0.14336041085895 | 0.605521473078826 | 0.559340619416886 | ASXL1/KLF15/CD2AP/MYO1E/IQGAP1 | 5 | FALSE | FALSE |
| robust_down | BP | GO:0072673 | lamellipodium morphogenesis | 5/1829 | 17/10880 | 0.14336041085895 | 0.605521473078826 | 0.559340619416886 | WASF2/MYO9B/CORO1C/PLEKHO1/RREB1 | 5 | FALSE | FALSE |
| robust_down | BP | GO:0097150 | neuronal stem cell population maintenance | 5/1829 | 17/10880 | 0.14336041085895 | 0.605521473078826 | 0.559340619416886 | HES1/FOXO1/MCPH1/FOXO3/PCM1 | 5 | FALSE | FALSE |
| robust_down | BP | GO:1902001 | fatty acid transmembrane transport | 5/1829 | 17/10880 | 0.14336041085895 | 0.605521473078826 | 0.559340619416886 | IRS2/ACSL1/SLC25A20/CPT1A/CD36 | 5 | FALSE | FALSE |
| robust_down | BP | GO:1903306 | negative regulation of regulated secretory pathway | 5/1829 | 17/10880 | 0.14336041085895 | 0.605521473078826 | 0.559340619416886 | FMR1/RAP1B/STXBP3/BCR/NCKAP1L | 5 | FALSE | FALSE |
| robust_down | BP | GO:1904294 | positive regulation of ERAD pathway | 5/1829 | 17/10880 | 0.14336041085895 | 0.605521473078826 | 0.559340619416886 | BAG6/TMX1/XBP1/BCAP31/SGTA | 5 | FALSE | FALSE |
| robust_down | BP | GO:0007162 | negative regulation of cell adhesion | 42/1829 | 213/10880 | 0.146375653950167 | 0.61775081474628 | 0.570637275022762 | KLF4/MMP2/PLXNB1/LRRC32/CORO2B/ADAM15/ARHGA | 42 | FALSE | FALSE |
| robust_down | BP | GO:0061138 | morphogenesis of a branching epithelium | 27/1829 | 131/10880 | 0.146612347043125 | 0.61824339141835 | 0.571092284717901 | SPRY2/PTCH1/CTNNBIP1/CTSH/PBX1/LAMA5/CSF1/LG | 27 | FALSE | FALSE |
| robust_down | BP | GO:0071479 | cellular response to ionizing radiation | 14/1829 | 62/10880 | 0.147558219244673 | 0.621723224667046 | 0.574306724124809 | KDM1A/WRN/RAD1/TNKS1BP1/EGR1/SIRT1/XRCC5/LIG4 | 14 | FALSE | FALSE |
| robust_down | BP | GO:0110020 | regulation of actomyosin structure organization | 18/1829 | 83/10880 | 0.148228127096018 | 0.624035571017796 | 0.576442716484516 | WASF2/CORO2B/LPAR1/ARHGAP6/SORBS3/RAC1/SMAD | 18 | FALSE | FALSE |
| robust_down | BP | GO:0002768 | immune response-regulating cell surface receptor signa | 45/1829 | 230/10880 | 0.149380325090503 | 0.627248434334943 | 0.579410546756128 | RELA/MALT1/C3/CREBBP/EP300/TNIP2/ADA/EIF2B5/NF | 45 | FALSE | FALSE |
| robust_down | BP | GO:0010660 | regulation of muscle cell apoptotic process | 13/1829 | 57/10880 | 0.150108941807787 | 0.627248434334943 | 0.579410546756128 | NUPR1/NACA/BAG1/ATF4/FOXO1/SIRT1/ZC3H12A/ATP | 13 | FALSE | FALSE |
| robust_down | BP | GO:0045921 | positive regulation of exocytosis | 13/1829 | 57/10880 | 0.150108941807787 | 0.627248434334943 | 0.579410546756128 | CADPS2/GATA2/DOC2B/RPH3AL/PPP3CA/HGS/SYT7/AN[illegible] | 13 | FALSE | FALSE |
| robust_down | BP | GO:0048678 | response to axon injury | 13/1829 | 57/10880 | 0.150108941807787 | 0.627248434334943 | 0.579410546756128 | KLF4/MMP2/PTPRS/CERS2/RGMA/NEO1/APOD/STK24/S | 13 | FALSE | FALSE |
| robust_down | BP | GO:0000082 | G1/S transition of mitotic cell cycle | 35/1829 | 175/10880 | 0.150385462076484 | 0.627248434334943 | 0.579410546756128 | CTDSP2/KLF4/EGFR/RBBP8/POLE/BCAT1/PPP3CA/ANX | 35 | FALSE | FALSE |
| robust_down | BP | GO:0007030 | Golgi organization | 26/1829 | 126/10880 | 0.150532663820304 | 0.627248434334943 | 0.579410546756128 | ARHGAP21/STX5/ZW10/SYNE1/ATL3/RBSN/AKAP9/YWH | 26 | FALSE | FALSE |
| robust_down | BP | GO:0002043 | blood vessel endothelial cell proliferation involved in sp | 6/1829 | 22/10880 | 0.151304056642409 | 0.627248434334943 | 0.579410546756128 | GATA2/MMRN2/AGTR1/ACVRL1/EPHA2/JCAD | 6 | FALSE | FALSE |
| robust_down | BP | GO:0007616 | long-term memory | 6/1829 | 22/10880 | 0.151304056642409 | 0.627248434334943 | 0.579410546756128 | NFATC4/ADCY1/MECP2/LDLR/SGK1/EIF2AK4 | 6 | FALSE | FALSE |
| robust_down | BP | GO:0010640 | regulation of platelet-derived growth factor receptor si | 6/1829 | 22/10880 | 0.151304056642409 | 0.627248434334943 | 0.579410546756128 | PHF14/APOD/HGS/PTPN12/CBLB/IL1R1 | 6 | FALSE | FALSE |
| robust_down | BP | GO:0015868 | purine ribonucleotide transport | 6/1829 | 22/10880 | 0.151304056642409 | 0.627248434334943 | 0.579410546756128 | CALHM2/SLC25A4/LRRC8A/LRRC8C/SLC25A24/ABCC4 | 6 | FALSE | FALSE |
| robust_down | BP | GO:0032941 | secretion by tissue | 6/1829 | 22/10880 | 0.151304056642409 | 0.627248434334943 | 0.579410546756128 | NEGR1/ADA/WNK3/PPP3CA/PRKCE/VAMP8 | 6 | FALSE | FALSE |
| robust_down | BP | GO:0033135 | regulation of peptidyl-serine phosphorylation | 6/1829 | 22/10880 | 0.151304056642409 | 0.627248434334943 | 0.579410546756128 | SPRY2/EGFR/RAF1/ARAF/MAD2L2/NSD1 | 6 | FALSE | FALSE |
| robust_down | BP | GO:0033598 | mammary gland epithelial cell proliferation | 6/1829 | 22/10880 | 0.151304056642409 | 0.627248434334943 | 0.579410546756128 | STAT6/AREG/EPHA2/CEBPB/RREB1/KDM5B | 6 | FALSE | FALSE |
| robust_down | BP | GO:0048741 | skeletal muscle fiber development | 6/1829 | 22/10880 | 0.151304056642409 | 0.627248434334943 | 0.579410546756128 | SKI/NACA/PPP3CA/PLEC/LARGE1/BIN3 | 6 | FALSE | FALSE |
| robust_down | BP | GO:0051875 | pigment granule localization | 6/1829 | 22/10880 | 0.151304056642409 | 0.627248434334943 | 0.579410546756128 | MYO7A/MLPH/BBS7/RAB11A/DCTN2/MYO5A | 6 | FALSE | FALSE |
| robust_down | BP | GO:0071715 | icosanoid transport | 6/1829 | 22/10880 | 0.151304056642409 | 0.627248434334943 | 0.579410546756128 | ANXA1/SLCO4A1/PLA2G2A/PLA2G12A/ABCC4/PLA2G5 | 6 | FALSE | FALSE |

| set | ONTOLOGY | ID | Description | GeneRatio | BgRatio | pvalue | p.adjust | qvalue | geneID | Count | contains_NPPA | contains_NPPB |
|---|---|---|---|---|---|---|---|---|---|---|---|---|
| robust_down | BP | GO:1901661 | quinone metabolic process | 6/1829 | 22/10880 | 0.151304056642409 | 0.627248434334943 | 0.579410546756128 | AIFM2/UBIAD1/ADCK2/COQ8A/PDSS2/PPTC7 | 6 | FALSE | FALSE |
| robust_down | BP | GO:1903077 | negative regulation of protein localization to plasma m | 6/1829 | 22/10880 | 0.151304056642409 | 0.627248434334943 | 0.579410546756128 | PID1/WNK3/PPP2R5A/TMBIM1/PPFIA1/RHOQ | 6 | FALSE | FALSE |
| robust_down | BP | GO:2000114 | regulation of establishment of cell polarity | 6/1829 | 22/10880 | 0.151304056642409 | 0.627248434334943 | 0.579410546756128 | GSN/RACK1/SHTN1/ABL2/FLOT2/RAP1B | 6 | FALSE | FALSE |
| robust_down | BP | GO:0034976 | response to endoplasmic reticulum stress | 48/1829 | 247/10880 | 0.151894729727773 | 0.628370212191187 | 0.58044677081895 | NUPR1/RACK1/MAN1A1/AUP1/PARP6/UFD1/ATF4/JAGN | 48 | FALSE | FALSE |
| robust_down | BP | GO:0008347 | glial cell migration | 12/1829 | 52/10880 | 0.152445558936422 | 0.628370212191187 | 0.58044677081895 | CSF1/APCDD1/CERS2/ZMIZ1/MMP14/SUN2/LAMB1/CD9 | 12 | FALSE | FALSE |
| robust_down | BP | GO:0042246 | tissue regeneration | 12/1829 | 52/10880 | 0.152445558936422 | 0.628370212191187 | 0.58044677081895 | ADAM15/NACA/NINJ2/PPP3CA/APOD/ANXA1/PTPN12/[illegible] | 12 | FALSE | FALSE |
| robust_down | BP | GO:0046928 | regulation of neurotransmitter secretion | 12/1829 | 52/10880 | 0.152445558936422 | 0.628370212191187 | 0.58044677081895 | DVL1/PPP3CA/SYN1/CASK/ATP2A2/NGF/STXBP5/FMR1/ | 12 | FALSE | FALSE |
| robust_down | BP | GO:0099536 | synaptic signaling | 88/1829 | 472/10880 | 0.152516031585925 | 0.628370212191187 | 0.58044677081895 | PMP22/CADPS2/CLSTN2/RELA/NLGN2/CYFIP1/CALHM2/ | 88 | FALSE | FALSE |
| robust_down | BP | GO:0015800 | acidic amino acid transport | 11/1829 | 47/10880 | 0.154469132896454 | 0.628370212191187 | 0.58044677081895 | SLC25A13/SLC1A1/CLN8/PSEN1/EPM2A/KCNJ8/VPS54/[illegible] | 11 | FALSE | FALSE |
| robust_down | BP | GO:0030837 | negative regulation of actin filament polymerization | 11/1829 | 47/10880 | 0.154469132896454 | 0.628370212191187 | 0.58044677081895 | GSN/EPS8/TMOD3/PRKCD/TMOD1/SPTBN1/TRIOBP/MY | 11 | FALSE | FALSE |
| robust_down | BP | GO:0046173 | polyol biosynthetic process | 11/1829 | 47/10880 | 0.154469132896454 | 0.628370212191187 | 0.58044677081895 | PTH1R/IP6K1/IMPA2/ACER3/PTAFR/PCK2/ACER2/GOT1/ | 11 | FALSE | FALSE |
| robust_down | BP | GO:0002220 | innate immune response activating cell surface receptor | 16/1829 | 73/10880 | 0.155131793941071 | 0.628370212191187 | 0.58044677081895 | RELA/CREBBP/EP300/TNIP2/NR1D1/IRAK1/NAGLU/GDI1 | 16 | FALSE | FALSE |
| robust_down | BP | GO:0048534 | hematopoietic or lymphoid organ development | 16/1829 | 73/10880 | 0.155131793941071 | 0.628370212191187 | 0.58044677081895 | LTBR/ASXL1/HES1/PBX1/ADA/NFKBIZ/BCL3/MAFB/RAF | 16 | FALSE | FALSE |
| robust_down | BP | GO:0010453 | regulation of cell fate commitment | 7/1829 | 27/10880 | 0.15526797432898 | 0.628370212191187 | 0.58044677081895 | BRD2/HES1/EP300/SOX17/MTA2/BRD4/MBD3 | 7 | FALSE | FALSE |
| robust_down | BP | GO:0014014 | negative regulation of gliogenesis | 7/1829 | 27/10880 | 0.15526797432898 | 0.628370212191187 | 0.58044677081895 | NEGR1/SKI/HES1/CERS2/DAAM2/LDLR/NR1D1 | 7 | FALSE | FALSE |
| robust_down | BP | GO:0035886 | vascular associated smooth muscle cell differentiation | 7/1829 | 27/10880 | 0.15526797432898 | 0.628370212191187 | 0.58044677081895 | HES1/NFATC4/ENG/NFATC3/PDGFB/CTH/QKI | 7 | FALSE | FALSE |
| robust_down | BP | GO:0052652 | cyclic purine nucleotide metabolic process | 7/1829 | 27/10880 | 0.15526797432898 | 0.628370212191187 | 0.58044677081895 | EPHA2/ADCY1/PDE4A/NPR2/ADCY9/RORA/GUCY1A2 | 7 | FALSE | FALSE |
| robust_down | BP | GO:0071604 | transforming growth factor beta production | 7/1829 | 27/10880 | 0.15526797432898 | 0.628370212191187 | 0.58044677081895 | KLF15/TSKU/SMAD3/FURIN/CD2AP/SMAD4/ATP6AP2 | 7 | FALSE | FALSE |
| robust_down | BP | GO:0090313 | regulation of protein targeting to membrane | 7/1829 | 27/10880 | 0.15526797432898 | 0.628370212191187 | 0.58044677081895 | SLC1A1/TCAF1/GDI1/STOM/INPP5K/MIEF1/KCNB1 | 7 | FALSE | FALSE |
| robust_down | BP | GO:0098901 | regulation of cardiac muscle cell action potential | 7/1829 | 27/10880 | 0.15526797432898 | 0.628370212191187 | 0.58044677081895 | JUP/AKAP9/ATP2A2/DSG2/DSP/TMEM161B/RYR2 | 7 | FALSE | FALSE |
| robust_down | BP | GO:0044772 | mitotic cell cycle phase transition | 64/1829 | 337/10880 | 0.155453987334387 | 0.628370212191187 | 0.58044677081895 | CTDSP2/KLF4/ZFP36L2/EGFR/EPS8/ZW10/RBBP8/POL | 64 | FALSE | FALSE |
| robust_down | BP | GO:0006887 | exocytosis | 47/1829 | 242/10880 | 0.155875683758774 | 0.628370212191187 | 0.58044677081895 | CADPS2/GATA2/DOC2B/ANXA3/JAGN1/RPH3AL/UNC13[illegible] | 47 | FALSE | FALSE |
| robust_down | BP | GO:0120039 | plasma membrane bounded cell projection morphogene | 87/1829 | 467/10880 | 0.155977085180612 | 0.628370212191187 | 0.58044677081895 | UST/NEGR1/WASF2/DCLK1/PTCH1/CYFIP1/PLXNB1/SSN | 87 | FALSE | FALSE |
| robust_down | BP | GO:0001541 | ovarian follicle development | 10/1829 | 42/10880 | 0.156037415142649 | 0.628370212191187 | 0.58044677081895 | MMP2/EIF2B5/RAC1/MMP14/NPR2/SCAPER/FOXO3/CE | 10 | FALSE | FALSE |
| robust_down | BP | GO:0002637 | regulation of immunoglobulin production | 10/1829 | 42/10880 | 0.156037415142649 | 0.628370212191187 | 0.58044677081895 | STAT6/RIF1/PKN1/MAD2L2/EXOSC6/IL27RA/XBP1/TP53 | 10 | FALSE | FALSE |
| robust_down | BP | GO:0031100 | animal organ regeneration | 10/1829 | 42/10880 | 0.156037415142649 | 0.628370212191187 | 0.58044677081895 | PTCH1/TGFBR3/IGF2R/ATIC/GUCD1/CPT1A/PTPRU/CEB[illegible] | 10 | FALSE | FALSE |
| robust_down | BP | GO:0032371 | regulation of sterol transport | 10/1829 | 42/10880 | 0.156037415142649 | 0.628370212191187 | 0.58044677081895 | PTCH1/PLTP/RXRA/ANXA2/SIRT1/FURIN/ABCA1/PPARG/ | 10 | FALSE | FALSE |
| robust_down | BP | GO:0032374 | regulation of cholesterol transport | 10/1829 | 42/10880 | 0.156037415142649 | 0.628370212191187 | 0.58044677081895 | PTCH1/PLTP/RXRA/ANXA2/SIRT1/FURIN/ABCA1/PPARG/ | 10 | FALSE | FALSE |
| robust_down | BP | GO:0070509 | calcium ion import | 10/1829 | 42/10880 | 0.156037415142649 | 0.628370212191187 | 0.58044677081895 | CALHM2/HES1/PDGFRB/CACNA1H/WNK3/PPP3CA/CASK | 10 | FALSE | FALSE |
| robust_down | BP | GO:0070613 | regulation of protein processing | 10/1829 | 42/10880 | 0.156037415142649 | 0.628370212191187 | 0.58044677081895 | GSN/GAS1/ENO1/ANXA2/ANXA2P2/MMP14/FURIN/PLA | 10 | FALSE | FALSE |
| robust_down | BP | GO:0180064 | protein O-linked glycosylation via xylose | 10/1829 | 42/10880 | 0.156037415142649 | 0.628370212191187 | 0.58044677081895 | UST/CHST7/HS6ST1/HS3ST3B1/DSEL/CSGALNACT2/CHST | 10 | FALSE | FALSE |
| robust_down | BP | GO:0006892 | post-Golgi vesicle-mediated transport | 22/1829 | 105/10880 | 0.156245231819431 | 0.628370212191187 | 0.58044677081895 | RACK1/CNST/LPAR1/RBSN/AP3S2/STXBP5/ANKFY1/SYS | 22 | FALSE | FALSE |
| robust_down | BP | GO:0060972 | left/right pattern formation | 19/1829 | 89/10880 | 0.156689627895637 | 0.628370212191187 | 0.58044677081895 | SOX18/SOX17/SNAI1/DVL1/ALG5/TBX3/TGFBR2/DAAM2 | 19 | FALSE | FALSE |
| robust_down | BP | GO:0009167 | purine ribonucleoside monophosphate metabolic proces | 8/1829 | 32/10880 | 0.156855370495119 | 0.628370212191187 | 0.58044677081895 | ADA/ATIC/CASK/GMPS/AK3/AK2/AK1/IMPDH1 | 8 | FALSE | FALSE |
| robust_down | BP | GO:0032885 | regulation of polysaccharide biosynthetic process | 8/1829 | 32/10880 | 0.156855370495119 | 0.628370212191187 | 0.58044677081895 | IRS1/IRS2/GSK3A/PPP1R3F/PDGFB/INPP5K/HAS2/AP2A1 | 8 | FALSE | FALSE |
| robust_down | BP | GO:0033280 | response to vitamin D | 8/1829 | 32/10880 | 0.156855370495119 | 0.628370212191187 | 0.58044677081895 | RXRA/NCOA3/GPRIN3/ABCB1/AQP3/KANK2/PIM1/ALPL | 8 | FALSE | FALSE |
| robust_down | BP | GO:0035633 | maintenance of blood-brain barrier | 8/1829 | 32/10880 | 0.156855370495119 | 0.628370212191187 | 0.58044677081895 | WNK3/SLC1A1/ACTB/ABCB1/CD2AP/NAGLU/LAMC1/LA | 8 | FALSE | FALSE |
| robust_down | BP | GO:0035850 | epithelial cell differentiation involved in kidney develop | 8/1829 | 32/10880 | 0.156855370495119 | 0.628370212191187 | 0.58044677081895 | ASXL1/GPR4/KLF15/OSR1/CD2AP/PDGFB/MYO1E/IQGA[illegible] | 8 | FALSE | FALSE |
| robust_down | BP | GO:0040001 | establishment of mitotic spindle localization | 8/1829 | 32/10880 | 0.156855370495119 | 0.628370212191187 | 0.58044677081895 | GPSM2/SPRY2/ZW10/CDK5RAP2/MCPH1/GPSM1/NDEL1 | 8 | FALSE | FALSE |
| robust_down | BP | GO:0045940 | positive regulation of steroid metabolic process | 8/1829 | 32/10880 | 0.156855370495119 | 0.628370212191187 | 0.58044677081895 | SREBF1/GPR146/AGTR1/MBTPS1/NR1D1/QKI/NR5A2/A | 8 | FALSE | FALSE |
| robust_down | BP | GO:0051150 | regulation of smooth muscle cell differentiation | 8/1829 | 32/10880 | 0.156855370495119 | 0.628370212191187 | 0.58044677081895 | FOXO4/SIRT1/MECP2/ENG/NFATC3/PDGFB/CTH/RBPMS | 8 | FALSE | FALSE |
| robust_down | BP | GO:0097178 | ruffle assembly | 8/1829 | 32/10880 | 0.156855370495119 | 0.628370212191187 | 0.58044677081895 | EPS8/ICAM1/AIF1L/RAC1/STON1/CORO1C/INPP5K/NDE[illegible] | 8 | FALSE | FALSE |
| robust_down | BP | GO:1900744 | regulation of p38MAPK cascade | 8/1829 | 32/10880 | 0.156855370495119 | 0.628370212191187 | 0.58044677081895 | SASH1/BMP2/DUSP1/ZC3H12A/MAP3K5/EZR/MAP3K4/[illegible] | 8 | FALSE | FALSE |
| robust_down | BP | GO:2000765 | regulation of cytoplasmic translation | 8/1829 | 32/10880 | 0.156855370495119 | 0.628370212191187 | 0.58044677081895 | ZNF385A/ALKBH3/FMR1/DHX9/NCK1/HNRNPU/SYNCRI[illegible] | 8 | FALSE | FALSE |
| robust_down | BP | GO:0034204 | lipid translocation | 9/1829 | 37/10880 | 0.156940124799157 | 0.628370212191187 | 0.58044677081895 | ATP11C/TMEM63B/ATP10A/ABCB1/ABCA1/ATP8B2/AT[illegible] | 9 | FALSE | FALSE |
| robust_down | BP | GO:0050850 | positive regulation of calcium-mediated signaling | 9/1829 | 37/10880 | 0.156940124799157 | 0.628370212191187 | 0.58044677081895 | NEGR1/PTBP1/ADA/PDGFRB/PDGFRA/PPP3CA/LMCD1/[illegible] | 9 | FALSE | FALSE |
| robust_down | BP | GO:0050856 | regulation of T cell receptor signaling pathway | 9/1829 | 37/10880 | 0.156940124799157 | 0.628370212191187 | 0.58044677081895 | RELA/MALT1/ADA/BCL10/EZR/CBLB/NCK1/NECTIN2/UB | 9 | FALSE | FALSE |
| robust_down | BP | GO:0032970 | regulation of actin filament-based process | 60/1829 | 315/10880 | 0.158345431331041 | 0.630187628753455 | 0.582125579830477 | GSN/WASF2/EPS8/CDC42EP2/CYFIP1/CORO2B/JUP/LP | 60 | FALSE | FALSE |
| robust_down | BP | GO:0046486 | glycerolipid metabolic process | 55/1829 | 287/10880 | 0.158469586087078 | 0.630187628753455 | 0.582125579830477 | SMPD4/SREBF1/APOB/C3/LPIN2/IP6K1/PIGH/DAGLA/IN | 55 | FALSE | FALSE |
| robust_down | BP | GO:1901654 | response to ketone | 33/1829 | 165/10880 | 0.158697371376588 | 0.630187628753455 | 0.582125579830477 | SREBF1/RELA/JUND/SP1/PIM3/ADAM15/TGFBR3/SERPI | 33 | FALSE | FALSE |
| robust_down | BP | GO:0042594 | response to starvation | 37/1829 | 187/10880 | 0.158752529592447 | 0.630187628753455 | 0.582125579830477 | CADPS2/SREBF1/KLF10/SP1/RIPOR1/WRN/ATF4/SZT2/F | 37 | FALSE | FALSE |
| robust_down | BP | GO:0000956 | nuclear-transcribed mRNA catabolic process | 24/1829 | 116/10880 | 0.158766052882749 | 0.630187628753455 | 0.582125579830477 | ZFP36L2/TNKS1BP1/DIS3L2/CNOT10/XRN2/SAMD4B/ZC | 24 | FALSE | FALSE |
| robust_down | BP | GO:0060560 | developmental growth involved in morphogenesis | 35/1829 | 176/10880 | 0.158843411446386 | 0.630187628753455 | 0.582125579830477 | SPRY2/DCLK1/CYFIP1/SSNA1/PTPRS/CPNE8/CSF1/SHT | 35 | FALSE | FALSE |
| robust_down | BP | GO:0050714 | positive regulation of protein secretion | 21/1829 | 100/10880 | 0.160391097734734 | 0.630187628753455 | 0.582125579830477 | NLGN2/IRS2/DOC2B/RPH3AL/PTPN23/UNC13B/SYBU/RA | 21 | FALSE | FALSE |
| robust_down | BP | GO:0003338 | metanephros morphogenesis | 4/1829 | 13/10880 | 0.161674373221826 | 0.630187628753455 | 0.582125579830477 | HES1/LGR4/PKD2/PKD1 | 4 | FALSE | FALSE |
| robust_down | BP | GO:0006047 | UDP-N-acetylglucosamine metabolic process | 4/1829 | 13/10880 | 0.161674373221826 | 0.630187628753455 | 0.582125579830477 | MGAT1/UAP1/GFPT2/GNPDA2 | 4 | FALSE | FALSE |
| robust_down | BP | GO:0006177 | GMP biosynthetic process | 4/1829 | 13/10880 | 0.161674373221826 | 0.630187628753455 | 0.582125579830477 | ADA/ATIC/GMPS/IMPDH1 | 4 | FALSE | FALSE |
| robust_down | BP | GO:0009190 | cyclic nucleotide biosynthetic process | 4/1829 | 13/10880 | 0.161674373221826 | 0.630187628753455 | 0.582125579830477 | ADCY1/NPR2/ADCY9/GUCY1A2 | 4 | FALSE | FALSE |
| robust_down | BP | GO:0010829 | negative regulation of D-glucose transmembrane transp | 4/1829 | 13/10880 | 0.161674373221826 | 0.630187628753455 | 0.582125579830477 | PID1/GSK3A/STXBP3/INPP5K | 4 | FALSE | FALSE |
| robust_down | BP | GO:0016137 | glycoside metabolic process | 4/1829 | 13/10880 | 0.161674373221826 | 0.630187628753455 | 0.582125579830477 | AKR1C1/GLA/NAGA/AKR1C3 | 4 | FALSE | FALSE |
| robust_down | BP | GO:0021895 | cerebral cortex neuron differentiation | 4/1829 | 13/10880 | 0.161674373221826 | 0.630187628753455 | 0.582125579830477 | LHX6/HES1/RAC1/PSEN1 | 4 | FALSE | FALSE |
| robust_down | BP | GO:0030539 | male genitalia development | 4/1829 | 13/10880 | 0.161674373221826 | 0.630187628753455 | 0.582125579830477 | LGR4/PDGFRA/TBX3/DHCR24 | 4 | FALSE | FALSE |

| set | ONTOLOGY | ID | Description | GeneRatio | BgRatio | pvalue | p.adjust | qvalue | geneID | Count | contains_NPPA | contains_NPPB |
|---|---|---|---|---|---|---|---|---|---|---|---|---|
| robust_down | BP | GO:0034656 | nucleobase-containing small molecule catabolic process | 4/1829 | 13/10880 | 0.161674373221826 | 0.630187628753455 | 0.582125579830477 | MGAT1/DPYD/ADA/GSK3A | 4 | FALSE | FALSE |
| robust_down | BP | GO:0035358 | regulation of peroxisome proliferator activated receptor | 4/1829 | 13/10880 | 0.161674373221826 | 0.630187628753455 | 0.582125579830477 | ASXL1/JUND/BMP2/SIRT1 | 4 | FALSE | FALSE |
| robust_down | BP | GO:0042559 | pteridine-containing compound biosynthetic process | 4/1829 | 13/10880 | 0.161674373221826 | 0.630187628753455 | 0.582125579830477 | ATIC/MTHFD1/FPGS/PTS | 4 | FALSE | FALSE |
| robust_down | BP | GO:0042730 | fibrinolysis | 4/1829 | 13/10880 | 0.161674373221826 | 0.630187628753455 | 0.582125579830477 | SERPING1/THBD/ANXA2/PLAUR | 4 | FALSE | FALSE |
| robust_down | BP | GO:0045623 | negative regulation of T-helper cell differentiation | 4/1829 | 13/10880 | 0.161674373221826 | 0.630187628753455 | 0.582125579830477 | ANXA1/ZC3H12A/BCL6/ZBTB7B | 4 | FALSE | FALSE |
| robust_down | BP | GO:0045686 | negative regulation of glial cell differentiation | 4/1829 | 13/10880 | 0.161674373221826 | 0.630187628753455 | 0.582125579830477 | HES1/DAAM2/LDLR/NR1D1 | 4 | FALSE | FALSE |
| robust_down | BP | GO:0046184 | aldehyde biosynthetic process | 4/1829 | 13/10880 | 0.161674373221826 | 0.630187628753455 | 0.582125579830477 | CACNA1H/BMP2/KDM3A/PDXK | 4 | FALSE | FALSE |
| robust_down | BP | GO:0046349 | amino sugar biosynthetic process | 4/1829 | 13/10880 | 0.161674373221826 | 0.630187628753455 | 0.582125579830477 | UAP1/GFPT2/GNPDA2/NANS | 4 | FALSE | FALSE |
| robust_down | BP | GO:0050655 | dermatan sulfate proteoglycan metabolic process | 4/1829 | 13/10880 | 0.161674373221826 | 0.630187628753455 | 0.582125579830477 | UST/DSEL/CSGALNACT2/DSE | 4 | FALSE | FALSE |
| robust_down | BP | GO:0051645 | Golgi localization | 4/1829 | 13/10880 | 0.161674373221826 | 0.630187628753455 | 0.582125579830477 | ARHGAP21/RIPOR1/TBCCD1/YWHAZ | 4 | FALSE | FALSE |
| robust_down | BP | GO:0055089 | fatty acid homeostasis | 4/1829 | 13/10880 | 0.161674373221826 | 0.630187628753455 | 0.582125579830477 | ACACB/SIRT1/GOT1/XBP1 | 4 | FALSE | FALSE |
| robust_down | BP | GO:0071071 | regulation of phospholipid biosynthetic process | 4/1829 | 13/10880 | 0.161674373221826 | 0.630187628753455 | 0.582125579830477 | ADGRF5/XBP1/PDGFB/LPIN1 | 4 | FALSE | FALSE |
| robust_down | BP | GO:0072540 | T-helper 17 cell lineage commitment | 4/1829 | 13/10880 | 0.161674373221826 | 0.630187628753455 | 0.582125579830477 | BRD2/EP300/BRD4/SOCS3 | 4 | FALSE | FALSE |
| robust_down | BP | GO:0097709 | connective tissue replacement | 4/1829 | 13/10880 | 0.161674373221826 | 0.630187628753455 | 0.582125579830477 | PPP3CA/FAM114A1/PPARG/TIMP1 | 4 | FALSE | FALSE |
| robust_down | BP | GO:1901298 | regulation of hydrogen peroxide-mediated programmed | 4/1829 | 13/10880 | 0.161674373221826 | 0.630187628753455 | 0.582125579830477 | RACK1/FOXO3/ENDOG/MET | 4 | FALSE | FALSE |
| robust_down | BP | GO:1902902 | negative regulation of autophagosome assembly | 4/1829 | 13/10880 | 0.161674373221826 | 0.630187628753455 | 0.582125579830477 | NUPR1/SEC22B/TMEM39A/PHF23 | 4 | FALSE | FALSE |
| robust_down | BP | GO:1903540 | establishment of protein localization to postsynaptic m | 4/1829 | 13/10880 | 0.161674373221826 | 0.630187628753455 | 0.582125579830477 | ARHGAP44/RAB8A/RAB11A/STX3 | 4 | FALSE | FALSE |
| robust_down | BP | GO:1903859 | regulation of dendrite extension | 4/1829 | 13/10880 | 0.161674373221826 | 0.630187628753455 | 0.582125579830477 | CPNE8/ITSN2/RNF157/SPAG9 | 4 | FALSE | FALSE |
| robust_down | BP | GO:1904177 | regulation of adipose tissue development | 4/1829 | 13/10880 | 0.161674373221826 | 0.630187628753455 | 0.582125579830477 | NCOA1/SIRT1/PPARG/KLF7 | 4 | FALSE | FALSE |
| robust_down | BP | GO:1904321 | response to forskolin | 4/1829 | 13/10880 | 0.161674373221826 | 0.630187628753455 | 0.582125579830477 | JUND/PIM3/FOS/ADCY1 | 4 | FALSE | FALSE |
| robust_down | BP | GO:0002752 | cell surface pattern recognition receptor signaling path | 14/1829 | 63/10880 | 0.16204364128362 | 0.630892600018402 | 0.582776785578807 | RELA/TNIP2/NR1D1/IRAK1/NAGLU/GDI1/CD14/PRKCE/Y | 14 | FALSE | FALSE |
| robust_down | BP | GO:1901990 | regulation of mitotic cell cycle phase transition | 49/1829 | 254/10880 | 0.162100097501332 | 0.630892600018402 | 0.582776785578807 | CTDSP2/KLF4/ZFP36L2/EGFR/ZW10/RBBP8/FOXO4/ST | 49 | FALSE | FALSE |
| robust_down | BP | GO:0042327 | positive regulation of phosphorylation | 36/1829 | 182/10880 | 0.16308642043535 | 0.634252320379893 | 0.585880272658314 | MUSK/RACK1/SPRY2/EGFR/SASH1/HES1/C3/RIPK1/PDG | 36 | FALSE | FALSE |
| robust_down | BP | GO:0051963 | regulation of synapse assembly | 25/1829 | 122/10880 | 0.165016671643682 | 0.640935391005329 | 0.59205365053083 | CLSTN2/NEGR1/MUSK/NLGN2/PTPN13/PTPRS/TRIM47/ | 25 | FALSE | FALSE |
| robust_down | BP | GO:0009416 | response to light stimulus | 43/1829 | 221/10880 | 0.165143646473603 | 0.640935391005329 | 0.59205365053083 | NMT2/GPSM2/MMP2/RELA/JUND/EGFR/KDM1A/WRN/ | 43 | FALSE | FALSE |
| robust_down | BP | GO:0002088 | lens development in camera-type eye | 13/1829 | 58/10880 | 0.165426755295379 | 0.640935391005329 | 0.59205365053083 | SPRY2/SKI/ATF4/TGFBR2/EPHA2/SMAD3/NECTIN1/TBC | 13 | FALSE | FALSE |
| robust_down | BP | GO:0006809 | nitric oxide biosynthetic process | 13/1829 | 58/10880 | 0.165426755295379 | 0.640935391005329 | 0.59205365053083 | KLF4/SLC7A6/RAC1/GLA/ZC3H12A/SMAD3/PKD2/NFATC | 13 | FALSE | FALSE |
| robust_down | BP | GO:0048708 | astrocyte differentiation | 13/1829 | 58/10880 | 0.165426755295379 | 0.640935391005329 | 0.59205365053083 | HES1/EIF2B5/BMP2/PLPP3/LDLR/PSEN1/NR1D1/NAGLU/ | 13 | FALSE | FALSE |
| robust_down | BP | GO:0043085 | positive regulation of catalytic activity | 44/1829 | 227/10880 | 0.16858287446252 | 0.649050720834986 | 0.599550054565211 | TBC1D2/RACK1/RPS2/SASH1/PLXNB1/WRN/PDGFRB/RF[illegible] | 44 | FALSE | FALSE |
| robust_down | BP | GO:0035019 | somatic stem cell population maintenance | 12/1829 | 53/10880 | 0.168695074531382 | 0.649050720834986 | 0.599550054565211 | GATA2/KLF4/ZFP36L2/KLF10/SKI/HES1/RIF1/RAF1/LIG4 | 12 | FALSE | FALSE |
| robust_down | BP | GO:0051145 | smooth muscle cell differentiation | 12/1829 | 53/10880 | 0.168695074531382 | 0.649050720834986 | 0.599550054565211 | HES1/FOXO4/TBX3/NFATC4/SIRT1/MECP2/ENG/NFATC3 | 12 | FALSE | FALSE |
| robust_down | BP | GO:0140962 | multicellular organismal-level chemical homeostasis | 12/1829 | 53/10880 | 0.168695074531382 | 0.649050720834986 | 0.599550054565211 | CTSH/EPAS1/NEO1/TMEM63B/HYAL2/ADGRF5/NAGLU/[illegible] | 12 | FALSE | FALSE |
| robust_down | BP | GO:1900024 | regulation of substrate adhesion-dependent cell spreadi | 12/1829 | 53/10880 | 0.168695074531382 | 0.649050720834986 | 0.599550054565211 | LIMS2/RAC1/GSK3A/PTK2/CORO1C/FLNA/TRIOBP/MYA | 12 | FALSE | FALSE |
| robust_down | BP | GO:0051960 | regulation of nervous system development | 59/1829 | 311/10880 | 0.168926105050155 | 0.649050720834986 | 0.599550054565211 | GATA2/CLSTN2/NEGR1/RELA/KDM1A/NLGN2/PTPN13/S | 59 | FALSE | FALSE |
| robust_down | BP | GO:0008064 | regulation of actin polymerization or depolymerization | 24/1829 | 117/10880 | 0.169611277751352 | 0.649050720834986 | 0.599550054565211 | GSN/EPS8/CDC42EP2/CYFIP1/BAIAP2/RAC1/TMOD3/DA | 24 | FALSE | FALSE |
| robust_down | BP | GO:0048839 | inner ear development | 24/1829 | 117/10880 | 0.169611277751352 | 0.649050720834986 | 0.599550054565211 | GATA2/SPRY2/MYO7A/HES1/CECR2/DVL1/BMP2/TSKU/ | 24 | FALSE | FALSE |
| robust_down | BP | GO:0098739 | import across plasma membrane | 24/1829 | 117/10880 | 0.169611277751352 | 0.649050720834986 | 0.599550054565211 | SLC9A7/IRS2/SLC5A6/ACSL1/SLC1A5/CACNA1H/PPP3CA | 24 | FALSE | FALSE |
| robust_down | BP | GO:0030217 | T cell differentiation | 40/1829 | 205/10880 | 0.170456402152902 | 0.649050720834986 | 0.599550054565211 | BRD2/ZFP36L2/STAT6/MALT1/EP300/ADA/RARA/NFKBI | 40 | FALSE | FALSE |
| robust_down | BP | GO:0060828 | regulation of canonical Wnt signaling pathway | 40/1829 | 205/10880 | 0.170456402152902 | 0.649050720834986 | 0.599550054565211 | TMEM88/TLE2/EGFR/CTNNBIP1/JUP/SHISA3/TLE1/LG | 40 | FALSE | FALSE |
| robust_down | BP | GO:0000280 | nuclear division | 52/1829 | 272/10880 | 0.170964744732335 | 0.649050720834986 | 0.599550054565211 | STAG1/EPS8/ANKLE2/ZW10/RAD1/PDGFRB/STAG2/CDK | 52 | FALSE | FALSE |
| robust_down | BP | GO:0002562 | somatic diversification of immune receptors via germline | 11/1829 | 48/10880 | 0.171771742244979 | 0.649050720834986 | 0.599550054565211 | STAT6/MSH6/NFKBIZ/RIF1/MAD2L2/EXOSC6/LIG4/IL27 | 11 | FALSE | FALSE |
| robust_down | BP | GO:0014009 | glial cell proliferation | 11/1829 | 48/10880 | 0.171771742244979 | 0.649050720834986 | 0.599550054565211 | NEGR1/SKI/HES1/CSF1/CERS2/AREG/PPP1CC/MECP2/E | 11 | FALSE | FALSE |
| robust_down | BP | GO:0016444 | somatic cell DNA recombination | 11/1829 | 48/10880 | 0.171771742244979 | 0.649050720834986 | 0.599550054565211 | STAT6/MSH6/NFKBIZ/RIF1/MAD2L2/EXOSC6/LIG4/IL27 | 11 | FALSE | FALSE |
| robust_down | BP | GO:0080164 | regulation of nitric oxide metabolic process | 11/1829 | 48/10880 | 0.171771742244979 | 0.649050720834986 | 0.599550054565211 | KLF4/RAC1/GLA/ZC3H12A/SMAD3/PKD2/NFATC3/PIK3C | 11 | FALSE | FALSE |
| robust_down | BP | GO:0042742 | defense response to bacterium | 28/1829 | 139/10880 | 0.17185190699733 | 0.649050720834986 | 0.599550054565211 | ADAMTS5/RNASE1/MCOLN1/ANXA3/MMRN2/NFKBIZ/B | 28 | FALSE | FALSE |
| robust_down | BP | GO:0007173 | epidermal growth factor receptor signaling pathway | 21/1829 | 101/10880 | 0.172192270684281 | 0.649050720834986 | 0.599550054565211 | GPRC5A/SPRY2/EGFR/AREG/ZFYVE28/ABL2/NPR2/PTPN | 21 | FALSE | FALSE |
| robust_down | BP | GO:0006614 | SRP-dependent cotranslational protein targeting to me | 5/1829 | 18/10880 | 0.172559574528223 | 0.649050720834986 | 0.599550054565211 | SEC63/SRPRB/SRP19/SRP54/SRP72 | 5 | FALSE | FALSE |
| robust_down | BP | GO:0006744 | ubiquinone biosynthetic process | 5/1829 | 18/10880 | 0.172559574528223 | 0.649050720834986 | 0.599550054565211 | UBIAD1/ADCK2/COQ8A/PDSS2/PPTC7 | 5 | FALSE | FALSE |
| robust_down | BP | GO:0006896 | Golgi to vacuole transport | 5/1829 | 18/10880 | 0.172559574528223 | 0.649050720834986 | 0.599550054565211 | RBSN/AP3S2/ANKFY1/VPS54/CCDC91 | 5 | FALSE | FALSE |
| robust_down | BP | GO:0010566 | regulation of ketone biosynthetic process | 5/1829 | 18/10880 | 0.172559574528223 | 0.649050720834986 | 0.599550054565211 | ADCK2/BMP2/EGR1/AKR1C3/PPTC7 | 5 | FALSE | FALSE |
| robust_down | BP | GO:0030212 | hyaluronan metabolic process | 5/1829 | 18/10880 | 0.172559574528223 | 0.649050720834986 | 0.599550054565211 | LYVE1/HYAL2/PDGFB/HAS2/AP2A1 | 5 | FALSE | FALSE |
| robust_down | BP | GO:0032692 | negative regulation of interleukin-1 production | 5/1829 | 18/10880 | 0.172559574528223 | 0.649050720834986 | 0.599550054565211 | ELF4/ZC3H12A/ERRFI1/ARRB2/GIT1 | 5 | FALSE | FALSE |
| robust_down | BP | GO:0035036 | sperm-egg recognition | 5/1829 | 18/10880 | 0.172559574528223 | 0.649050720834986 | 0.599550054565211 | FOLR2/CD9/TCP1/CCT7/VDAC2 | 5 | FALSE | FALSE |
| robust_down | BP | GO:0036480 | neuron intrinsic apoptotic signaling pathway in response | 5/1829 | 18/10880 | 0.172559574528223 | 0.649050720834986 | 0.599550054565211 | MMP2/ATF4/NONO/DAXX/MAP3K5 | 5 | FALSE | FALSE |
| robust_down | BP | GO:0039535 | regulation of RIG-I signaling pathway | 5/1829 | 18/10880 | 0.172559574528223 | 0.649050720834986 | 0.599550054565211 | BIRC2/GPATCH3/UFD1/BIRC3/RNF125 | 5 | FALSE | FALSE |
| robust_down | BP | GO:0045542 | positive regulation of cholesterol biosynthetic process | 5/1829 | 18/10880 | 0.172559574528223 | 0.649050720834986 | 0.599550054565211 | SREBF1/GPR146/MBTPS1/QKI/ABCG1 | 5 | FALSE | FALSE |
| robust_down | BP | GO:0045830 | positive regulation of isotype switching | 5/1829 | 18/10880 | 0.172559574528223 | 0.649050720834986 | 0.599550054565211 | STAT6/RIF1/MAD2L2/EXOSC6/TP53BP1 | 5 | FALSE | FALSE |
| robust_down | BP | GO:0046639 | negative regulation of alpha-beta T cell differentiation | 5/1829 | 18/10880 | 0.172559574528223 | 0.649050720834986 | 0.599550054565211 | ANXA1/ZC3H12A/SLC4A2/BCL6/ZBTB7B | 5 | FALSE | FALSE |
| robust_down | BP | GO:0046831 | regulation of RNA export from nucleus | 5/1829 | 18/10880 | 0.172559574528223 | 0.649050720834986 | 0.599550054565211 | NUP153/DHX9/DDX39A/NRDE2/THOC2 | 5 | FALSE | FALSE |
| robust_down | BP | GO:0070977 | bone maturation | 5/1829 | 18/10880 | 0.172559574528223 | 0.649050720834986 | 0.599550054565211 | PLXNB1/BMP2/RFLNB/EBP/RHOA | 5 | FALSE | FALSE |
| robust_down | BP | GO:0071305 | cellular response to vitamin D | 5/1829 | 18/10880 | 0.172559574528223 | 0.649050720834986 | 0.599550054565211 | RXRA/NCOA3/GPRIN3/KANK2/PIM1 | 5 | FALSE | FALSE |
| robust_down | BP | GO:0071514 | genomic imprinting | 5/1829 | 18/10880 | 0.172559574528223 | 0.649050720834986 | 0.599550054565211 | MTA2/MECP2/GSK3A/ZFP57/CTCF | 5 | FALSE | FALSE |

| set | ONTOLOGY | ID | Description | GeneRatio | BgRatio | pvalue | p.adjust | qvalue | geneID | Count | contains_NPPA | contains_NPPB |
|---|---|---|---|---|---|---|---|---|---|---|---|---|
| robust_down | BP | GO:0098801 | regulation of renal system process | 5/1829 | 18/10880 | 0.172559574528223 | 0.649050720834986 | 0.599550054565211 | CORO2B/EMP2/AGTR1/PDGFB/INPP5K | 5 | FALSE | FALSE |
| robust_down | BP | GO:0106120 | positive regulation of sterol biosynthetic process | 5/1829 | 18/10880 | 0.172559574528223 | 0.649050720834986 | 0.599550054565211 | SREBF1/GPR146/MBTPS1/QKI/ABCG1 | 5 | FALSE | FALSE |
| robust_down | BP | GO:1901663 | quinone biosynthetic process | 5/1829 | 18/10880 | 0.172559574528223 | 0.649050720834986 | 0.599550054565211 | UBIAD1/ADCK2/COQ8A/PDSS2/PPTC7 | 5 | FALSE | FALSE |
| robust_down | BP | GO:1905146 | lysosomal protein catabolic process | 5/1829 | 18/10880 | 0.172559574528223 | 0.649050720834986 | 0.599550054565211 | CTSH/DPP7/LDLR/TPP1/VPS13A | 5 | FALSE | FALSE |
| robust_down | BP | GO:2000353 | positive regulation of endothelial cell apoptotic process | 5/1829 | 18/10880 | 0.172559574528223 | 0.649050720834986 | 0.599550054565211 | FOXO3/XBP1/CCL2/RGCC/AKR1C3 | 5 | FALSE | FALSE |
| robust_down | BP | GO:2001135 | regulation of endocytic recycling | 5/1829 | 18/10880 | 0.172559574528223 | 0.649050720834986 | 0.599550054565211 | ARHGAP44/EHD2/RAB11A/ATP9A/ZDHHC2 | 5 | FALSE | FALSE |
| robust_down | BP | GO:0015695 | organic cation transport | 15/1829 | 69/10880 | 0.172994014211952 | 0.650210178872495 | 0.600621085083073 | SLC1A5/SLC7A6/SLC25A20/SLC1A1/SLC22A3/PSEN1/AC | 15 | FALSE | FALSE |
| robust_down | BP | GO:0030148 | sphingolipid biosynthetic process | 18/1829 | 85/10880 | 0.173602828278121 | 0.651257116382281 | 0.60158817659221 | SMPD4/ST6GALNAC3/CERS2/FUT1/ACER3/B4GALT3/PR | 18 | FALSE | FALSE |
| robust_down | BP | GO:0002700 | regulation of production of molecular mediator of imm | 23/1829 | 112/10880 | 0.17437338657368 | 0.651257116382281 | 0.60158817659221 | STAT6/AXL/MALT1/TNFRSF1B/CD55/RIF1/BCL10/SIRT1/ | 23 | FALSE | FALSE |
| robust_down | BP | GO:0031102 | neuron projection regeneration | 10/1829 | 43/10880 | 0.174544302401187 | 0.651257116382281 | 0.60158817659221 | KLF4/MMP2/PTPRS/CERS2/RGMA/NEO1/APOD/ULK1/S | 10 | FALSE | FALSE |
| robust_down | BP | GO:0045670 | regulation of osteoclast differentiation | 10/1829 | 43/10880 | 0.174544302401187 | 0.651257116382281 | 0.60158817659221 | KLF10/CSF1/PPP3CA/MAFB/FOS/CEBPB/CORO1C/TLR4/[illegible] | 10 | FALSE | FALSE |
| robust_down | BP | GO:1905314 | semi-lunar valve development | 10/1829 | 43/10880 | 0.174544302401187 | 0.651257116382281 | 0.60158817659221 | ADAMTS5/TNFRSF1B/SNAI1/BMP2/TGFBR2/TNFRSF1A/[illegible] | 10 | FALSE | FALSE |
| robust_down | BP | GO:0034504 | protein localization to nucleus | 56/1829 | 295/10880 | 0.174877404319019 | 0.651257116382281 | 0.60158817659221 | MORC3/DCLK1/TOR1B/WRN/CREBBP/JUP/MCOLN1/SYN | 56 | FALSE | FALSE |
| robust_down | BP | GO:0043524 | negative regulation of neuron apoptotic process | 25/1829 | 123/10880 | 0.175828546759482 | 0.651257116382281 | 0.60158817659221 | PCDHGC3/AXL/OXR1/ATF4/NFATC4/SIRT1/SLC1A1/MEC | 25 | FALSE | FALSE |
| robust_down | BP | GO:0061572 | actin filament bundle organization | 27/1829 | 134/10880 | 0.17671611040578 | 0.651257116382281 | 0.60158817659221 | WASF2/EPS8/CORO2B/LPAR1/AIF1L/ARHGAP6/BAIAP2/ | 27 | FALSE | FALSE |
| robust_down | BP | GO:0001523 | retinoid metabolic process | 9/1829 | 38/10880 | 0.176843832626169 | 0.651257116382281 | 0.60158817659221 | ADH1B/AKR1C1/LDLR/RDH10/RETSAT/AKR1C3/ALDH1A | 9 | FALSE | FALSE |
| robust_down | BP | GO:0031103 | axon regeneration | 9/1829 | 38/10880 | 0.176843832626169 | 0.651257116382281 | 0.60158817659221 | KLF4/MMP2/PTPRS/CERS2/RGMA/NEO1/APOD/STK24/ | 9 | FALSE | FALSE |
| robust_down | BP | GO:0055010 | ventricular cardiac muscle tissue morphogenesis | 9/1829 | 38/10880 | 0.176843832626169 | 0.651257116382281 | 0.60158817659221 | TGFBR3/MYH6/ENG/NAGLU/SMAD4/TGFBR1/DSP/RYR2 | 9 | FALSE | FALSE |
| robust_down | BP | GO:1903670 | regulation of sprouting angiogenesis | 9/1829 | 38/10880 | 0.176843832626169 | 0.651257116382281 | 0.60158817659221 | KLF4/FUT1/GLUL/DSG2/JCAD/PDPK1/PIK3CB/JMJD8/ITG | 9 | FALSE | FALSE |
| robust_down | BP | GO:0044770 | cell cycle phase transition | 77/1829 | 414/10880 | 0.176896579753849 | 0.651257116382281 | 0.60158817659221 | CTDSP2/KLF4/ZFP36L2/EGFR/EPS8/ZW10/RBBP8/POL | 77 | FALSE | FALSE |
| robust_down | BP | GO:0071214 | cellular response to abiotic stimulus | 49/1829 | 256/10880 | 0.17692173707748 | 0.651257116382281 | 0.60158817659221 | NMT2/LTBR/MMP2/PALM/KDM1A/WRN/CREBBP/MCO[illegible] | 49 | FALSE | FALSE |
| robust_down | BP | GO:0104004 | cellular response to environmental stimulus | 49/1829 | 256/10880 | 0.17692173707748 | 0.651257116382281 | 0.60158817659221 | NMT2/LTBR/MMP2/PALM/KDM1A/WRN/CREBBP/MCO[illegible] | 49 | FALSE | FALSE |
| robust_down | BP | GO:0030879 | mammary gland development | 20/1829 | 96/10880 | 0.17698251381235 | 0.651257116382281 | 0.60158817659221 | STAT6/PTCH1/IRS2/CSF1/AREG/TBX3/TGFBR2/NCOA1/ | 20 | FALSE | FALSE |
| robust_down | BP | GO:0051961 | negative regulation of nervous system development | 20/1829 | 96/10880 | 0.17698251381235 | 0.651257116382281 | 0.60158817659221 | GATA2/NEGR1/PTPN13/SKI/HES1/PTPRS/CERS2/RGMA | 20 | FALSE | FALSE |
| robust_down | BP | GO:0006643 | membrane lipid metabolic process | 33/1829 | 167/10880 | 0.177014416386753 | 0.651257116382281 | 0.60158817659221 | SMPD4/PIGH/SGPP2/ST6GALNAC3/CERS2/FUT1/ACER3/ | 33 | FALSE | FALSE |
| robust_down | BP | GO:0045165 | cell fate commitment | 31/1829 | 156/10880 | 0.17723020189663 | 0.651257116382281 | 0.60158817659221 | GATA2/BRD2/GAS1/KLF4/STAT6/SPRY2/TM2D3/SOX18/ | 31 | FALSE | FALSE |
| robust_down | BP | GO:0001709 | cell fate determination | 6/1829 | 23/10880 | 0.177316851209847 | 0.651257116382281 | 0.60158817659221 | GATA2/KLF4/EBF2/PTCH1/HES1/SOX17 | 6 | FALSE | FALSE |
| robust_down | BP | GO:0002067 | glandular epithelial cell differentiation | 6/1829 | 23/10880 | 0.177316851209847 | 0.651257116382281 | 0.60158817659221 | GATA2/BMP2/RARA/GPAT4/XBP1/NR5A2 | 6 | FALSE | FALSE |
| robust_down | BP | GO:0003094 | glomerular filtration | 6/1829 | 23/10880 | 0.177316851209847 | 0.651257116382281 | 0.60158817659221 | CORO2B/EMP2/TBC1D8B/ADGRF5/PDGFB/MYO1E | 6 | FALSE | FALSE |
| robust_down | BP | GO:0006613 | cotranslational protein targeting to membrane | 6/1829 | 23/10880 | 0.177316851209847 | 0.651257116382281 | 0.60158817659221 | SEC63/SSR2/SRPRB/SRP19/SRP54/SRP72 | 6 | FALSE | FALSE |
| robust_down | BP | GO:0010574 | regulation of vascular endothelial growth factor product | 6/1829 | 23/10880 | 0.177316851209847 | 0.651257116382281 | 0.60158817659221 | RELA/C3/ATF4/NDRG2/C3AR1/RORA | 6 | FALSE | FALSE |
| robust_down | BP | GO:0032715 | negative regulation of interleukin-6 production | 6/1829 | 23/10880 | 0.177316851209847 | 0.651257116382281 | 0.60158817659221 | ELF4/ZC3H12A/ARRB2/IL27RA/TLR4/NCKAP1L | 6 | FALSE | FALSE |
| robust_down | BP | GO:0039529 | RIG-I signaling pathway | 6/1829 | 23/10880 | 0.177316851209847 | 0.651257116382281 | 0.60158817659221 | BIRC2/GPATCH3/UFD1/BIRC3/RNF125/CLPB | 6 | FALSE | FALSE |
| robust_down | BP | GO:0051491 | positive regulation of filopodium assembly | 6/1829 | 23/10880 | 0.177316851209847 | 0.651257116382281 | 0.60158817659221 | PALM/FMR1/FNBP1L/DOCK11/TGFBR1/RHOQ | 6 | FALSE | FALSE |
| robust_down | BP | GO:0060914 | heart formation | 6/1829 | 23/10880 | 0.177316851209847 | 0.651257116382281 | 0.60158817659221 | HES1/SOX17/BMP2/EMP2/PIM1/RBPJ | 6 | FALSE | FALSE |
| robust_down | BP | GO:0071295 | cellular response to vitamin | 6/1829 | 23/10880 | 0.177316851209847 | 0.651257116382281 | 0.60158817659221 | RXRA/NCOA3/GPRIN3/FOLR2/KANK2/PIM1 | 6 | FALSE | FALSE |
| robust_down | BP | GO:0086013 | membrane repolarization during cardiac muscle cell acti | 6/1829 | 23/10880 | 0.177316851209847 | 0.651257116382281 | 0.60158817659221 | KCNIP2/YWHAE/KCNJ8/ATP1A1/FLNA/KCND3 | 6 | FALSE | FALSE |
| robust_down | BP | GO:0090659 | walking behavior | 6/1829 | 23/10880 | 0.177316851209847 | 0.651257116382281 | 0.60158817659221 | OXR1/NPC1/CLN8/ARRB2/LARGE1/ABHD12 | 6 | FALSE | FALSE |
| robust_down | BP | GO:1904376 | negative regulation of protein localization to cell periphe | 6/1829 | 23/10880 | 0.177316851209847 | 0.651257116382281 | 0.60158817659221 | PID1/WNK3/PPP2R5A/TMBIM1/PPFIA1/RHOQ | 6 | FALSE | FALSE |
| robust_down | BP | GO:0048858 | cell projection morphogenesis | 87/1829 | 471/10880 | 0.17764158863108 | 0.651632624104836 | 0.601935045747917 | UST/NEGR1/WASF2/DCLK1/PTCH1/CYFIP1/PLXNB1/SSN | 87 | FALSE | FALSE |
| robust_down | BP | GO:0045471 | response to ethanol | 17/1829 | 80/10880 | 0.178273942138712 | 0.651632624104836 | 0.601935045747917 | SREBF1/RELA/EEF1B2/EPS8/BIRC2/VCAM1/RARA/FOS/R | 17 | FALSE | FALSE |
| robust_down | BP | GO:0021799 | cerebral cortex radially oriented cell migration | 8/1829 | 33/10880 | 0.178407849161987 | 0.651632624104836 | 0.601935045747917 | LHX6/ZMIZ1/RAC1/SUN2/LAMB1/NDEL1/FBXO45/ADGR | 8 | FALSE | FALSE |
| robust_down | BP | GO:0045332 | phospholipid translocation | 8/1829 | 33/10880 | 0.178407849161987 | 0.651632624104836 | 0.601935045747917 | ATP11C/TMEM63B/ATP10A/ABCB1/ABCA1/ATP8B2/ATP | 8 | FALSE | FALSE |
| robust_down | BP | GO:0051693 | actin filament capping | 8/1829 | 33/10880 | 0.178407849161987 | 0.651632624104836 | 0.601935045747917 | GSN/EPS8/TMOD3/TMOD1/SPTBN1/TRIOBP/ADD1/FLII | 8 | FALSE | FALSE |
| robust_down | BP | GO:0007157 | heterophilic cell-cell adhesion via plasma membrane cel | 7/1829 | 28/10880 | 0.178810116530999 | 0.651632624104836 | 0.601935045747917 | ICAM1/VCAM1/NECTIN1/CD164/NECTIN3/CBLN1/ITGA5 | 7 | FALSE | FALSE |
| robust_down | BP | GO:0009112 | nucleobase metabolic process | 7/1829 | 28/10880 | 0.178810116530999 | 0.651632624104836 | 0.601935045747917 | KDM1A/DPYD/ADA/GMPS/SHMT1/CMPK1/GMPR | 7 | FALSE | FALSE |
| robust_down | BP | GO:0009187 | cyclic nucleotide metabolic process | 7/1829 | 28/10880 | 0.178810116530999 | 0.651632624104836 | 0.601935045747917 | EPHA2/ADCY1/PDE4A/NPR2/ADCY9/RORA/GUCY1A2 | 7 | FALSE | FALSE |
| robust_down | BP | GO:0043045 | epigenetic programming of gene expression | 7/1829 | 28/10880 | 0.178810116530999 | 0.651632624104836 | 0.601935045747917 | MTA2/TET3/MECP2/GSK3A/ZFP57/SUV39H1/CTCF | 7 | FALSE | FALSE |
| robust_down | BP | GO:0045048 | protein insertion into ER membrane | 7/1829 | 28/10880 | 0.178810116530999 | 0.651632624104836 | 0.601935045747917 | UBL4A/BAG6/TMCO1/NCLN/NOMO2/EMC1/SGTA | 7 | FALSE | FALSE |
| robust_down | BP | GO:1902547 | regulation of cellular response to vascular endothelial g | 7/1829 | 28/10880 | 0.178810116530999 | 0.651632624104836 | 0.601935045747917 | DCN/SPRY2/JCAD/CD63/PIK3CB/ITGA5/ADGRG1 | 7 | FALSE | FALSE |
| robust_down | BP | GO:0030832 | regulation of actin filament length | 24/1829 | 118/10880 | 0.180846309065917 | 0.65765774920019 | 0.607500657130391 | GSN/EPS8/CDC42EP2/CYFIP1/BAIAP2/RAC1/TMOD3/DA | 24 | FALSE | FALSE |
| robust_down | BP | GO:0035967 | cellular response to topologically incorrect protein | 24/1829 | 118/10880 | 0.180846309065917 | 0.65765774920019 | 0.607500657130391 | RACK1/RXRA/PARP6/UFD1/ATF4/RARA/NCOA3/FUT1/SI | 24 | FALSE | FALSE |
| robust_down | BP | GO:0051147 | regulation of muscle cell differentiation | 24/1829 | 118/10880 | 0.180846309065917 | 0.65765774920019 | 0.607500657130391 | MAML1/NACA/FOXO4/PTBP1/BMP2/SIRT1/MECP2/MSX | 24 | FALSE | FALSE |
| robust_down | BP | GO:0048588 | developmental cell growth | 34/1829 | 173/10880 | 0.181485726007385 | 0.658638853856938 | 0.608406936611493 | DCLK1/CYFIP1/SSNA1/PTPRS/CPNE8/SHTN1/DVL1/RGM | 34 | FALSE | FALSE |
| robust_down | BP | GO:0072080 | nephron tubule development | 13/1829 | 59/10880 | 0.181499548316874 | 0.658638853856938 | 0.608406936611493 | PTCH1/CTNNBIP1/HES1/PBX1/LAMA5/LGR4/BMP2/HS3 | 13 | FALSE | FALSE |
| robust_down | BP | GO:0140895 | cell surface toll-like receptor signaling pathway | 13/1829 | 59/10880 | 0.181499548316874 | 0.658638853856938 | 0.608406936611493 | RELA/TNIP2/NR1D1/IRAK1/NAGLU/GDI1/CD14/PRKCE/Y | 13 | FALSE | FALSE |
| robust_down | BP | GO:0042445 | hormone metabolic process | 26/1829 | 129/10880 | 0.181764616468284 | 0.659136571893786 | 0.608866695558785 | ADH1B/AKR1C1/HSD17B4/PDGFRA/TPO/CACNA1H/BMP | 26 | FALSE | FALSE |
| robust_down | BP | GO:0032535 | regulation of cellular component size | 51/1829 | 268/10880 | 0.182865170472639 | 0.662511259935805 | 0.611984008789915 | GSN/KDM1A/EPS8/CDC42EP2/CYFIP1/PTPRS/BAIAP2/ | 51 | FALSE | FALSE |
| robust_down | BP | GO:0031503 | protein-containing complex localization | 16/1829 | 75/10880 | 0.18308093036068 | 0.662511259935805 | 0.611984008789915 | GPSM2/AKAP9/ARHGAP44/SLC1A1/EPB41L3/EZR/RAB8A | 16 | FALSE | FALSE |
| robust_down | BP | GO:0051492 | regulation of stress fiber assembly | 16/1829 | 75/10880 | 0.18308093036068 | 0.662511259935805 | 0.611984008789915 | WASF2/CORO2B/LPAR1/ARHGAP6/SORBS3/RAC1/SMAD | 16 | FALSE | FALSE |
| robust_down | BP | GO:0043603 | amide metabolic process | 65/1829 | 347/10880 | 0.18331309830808 | 0.662885891636165 | 0.612330068734358 | SMPD4/RELA/ACSM3/SP1/CTSH/SLC5A6/COASY/HSD17 | 65 | FALSE | FALSE |
| robust_down | BP | GO:0150115 | cell-substrate junction organization | 21/1829 | 102/10880 | 0.184439107040259 | 0.666489984977878 | 0.615659291382632 | CORO2B/TEK/ARHGAP6/APOD/RAC1/ITGB4/STON1/AC | 21 | FALSE | FALSE |

| set | ONTOLOGY | ID | Description | GeneRatio | BgRatio | pvalue | p.adjust | qvalue | geneID | Count | contains_NPPA | contains_NPPB |
|---|---|---|---|---|---|---|---|---|---|---|---|---|
| robust_down | BP | GO:0034142 | toll-like receptor 4 signaling pathway | 12/1829 | 54/10880 | 0.185759184938921 | 0.670320084026791 | 0.619197283129735 | RELA/NR1D1/IRAK1/NAGLU/GDI1/CD14/PRKCE/YWHAE/ | 12 | FALSE | FALSE |
| robust_down | BP | GO:0042255 | ribosome assembly | 12/1829 | 54/10880 | 0.185759184938921 | 0.670320084026791 | 0.619197283129735 | DHX37/NPM1/RPL5/NIP7/RPS6/XRCC5/RPSA/MTERF3/D | 12 | FALSE | FALSE |
| robust_down | BP | GO:0090068 | positive regulation of cell cycle process | 33/1829 | 168/10880 | 0.186589096685219 | 0.672737616913747 | 0.621430439842701 | GPSM2/EGFR/PKP4/PBX1/PDGFRB/NPM1/ANXA1/ANAP | 33 | FALSE | FALSE |
| robust_down | BP | GO:0006997 | nucleus organization | 25/1829 | 124/10880 | 0.187008715372399 | 0.672737616913747 | 0.621430439842701 | TOR1B/ANKLE2/SYNE1/AHCTF1/NUP205/TMEM201/RRN | 25 | FALSE | FALSE |
| robust_down | BP | GO:0045814 | negative regulation of gene expression, epigenetic | 25/1829 | 124/10880 | 0.187008715372399 | 0.672737616913747 | 0.621430439842701 | EHMT1/EPC1/RIF1/PPM1D/SIRT1/DOT1L/CDK2/MECP | 25 | FALSE | FALSE |
| robust_down | BP | GO:0006639 | acylglycerol metabolic process | 18/1829 | 86/10880 | 0.187081895019872 | 0.672737616913747 | 0.621430439842701 | SREBF1/APOB/C3/LPIN2/DAGLA/ACSL1/FUT1/SIRT1/PC | 18 | FALSE | FALSE |
| robust_down | BP | GO:0007029 | endoplasmic reticulum organization | 18/1829 | 86/10880 | 0.187081895019872 | 0.672737616913747 | 0.621430439842701 | SMPD4/TOR1B/ATL3/JAGN1/UBL4A/SHTN1/RETREG2/B | 18 | FALSE | FALSE |
| robust_down | BP | GO:0061448 | connective tissue development | 40/1829 | 207/10880 | 0.187525715167382 | 0.673863326539413 | 0.622470295813625 | PTH1R/EBF2/CSF1/PDGFRB/SNAI1/GPR4/BMP2/ZNF219 | 40 | FALSE | FALSE |
| robust_down | BP | GO:0019217 | regulation of fatty acid metabolic process | 15/1829 | 70/10880 | 0.188022674295321 | 0.674708106297903 | 0.623250647385604 | SREBF1/IRS1/IRS2/ACACB/ACADVL/WDTC1/SIRT1/LON | 15 | FALSE | FALSE |
| robust_down | BP | GO:0060021 | roof of mouth development | 15/1829 | 70/10880 | 0.188022674295321 | 0.674708106297903 | 0.623250647385604 | SKI/LRRC32/TGFBR3/SNAI1/PDGFRA/TBX3/TGFBR2/BBS | 15 | FALSE | FALSE |
| robust_down | BP | GO:0030865 | cortical cytoskeleton organization | 11/1829 | 49/10880 | 0.189959457474815 | 0.680839527573992 | 0.628914448137435 | FMNL2/RAC1/EHD2/EPB41L3/RHOBTB2/PLEC/EZR/PPFI | 11 | FALSE | FALSE |
| robust_down | BP | GO:1903532 | positive regulation of secretion by cell | 36/1829 | 185/10880 | 0.189995583281855 | 0.680839527573992 | 0.628914448137435 | CADPS2/GATA2/NLGN2/IRS2/DOC2B/RPH3AL/PTPN23/U | 36 | FALSE | FALSE |
| robust_down | BP | GO:0060537 | muscle tissue development | 63/1829 | 337/10880 | 0.192321646357655 | 0.686311061274374 | 0.63396868846614 | NUPR1/PTCH1/SKI/MAML1/EP300/NACA/PDGFRB/TGFB | 63 | FALSE | FALSE |
| robust_down | BP | GO:0051783 | regulation of nuclear division | 17/1829 | 81/10880 | 0.192407870688794 | 0.686311061274374 | 0.63396868846614 | ZW10/RAD1/PDGFRB/CDK5RAP2/DUSP1/ANAPC5/MSX1 | 17 | FALSE | FALSE |
| robust_down | BP | GO:0009410 | response to xenobiotic stimulus | 49/1829 | 258/10880 | 0.192480236485272 | 0.686311061274374 | 0.63396868846614 | SREBF1/MMP2/RELA/PTCH1/C1orf115/AKR1C1/PPP1R1 | 49 | FALSE | FALSE |
| robust_down | BP | GO:1902905 | positive regulation of supramolecular fiber organization | 28/1829 | 141/10880 | 0.192870293146155 | 0.686311061274374 | 0.63396868846614 | GSN/WASF2/CDC42EP2/CYFIP1/LPAR1/BAIAP2/SORBS3 | 28 | FALSE | FALSE |
| robust_down | BP | GO:1903533 | regulation of protein targeting | 14/1829 | 65/10880 | 0.193095163880099 | 0.686311061274374 | 0.63396868846614 | SREBF1/RHOU/SLC1A1/TCAF1/BNIP3L/GSK3A/GDI1/STO | 14 | FALSE | FALSE |
| robust_down | BP | GO:0031529 | ruffle organization | 10/1829 | 44/10880 | 0.19402139259815 | 0.686311061274374 | 0.63396868846614 | EPS8/CYFIP1/ICAM1/AIF1L/RAC1/STON1/ARFIP2/CORO1 | 10 | FALSE | FALSE |
| robust_down | BP | GO:0010977 | negative regulation of neuron projection development | 19/1829 | 92/10880 | 0.195301288080911 | 0.686311061274374 | 0.63396868846614 | PMP22/HES1/PTPRS/LPAR1/IL15RA/CERS2/RGMA/NEO | 19 | FALSE | FALSE |
| robust_down | BP | GO:0044272 | sulfur compound biosynthetic process | 19/1829 | 92/10880 | 0.195301288080911 | 0.686311061274374 | 0.63396868846614 | SP1/COASY/ACACB/MPST/ACSL1/ACSS1/FASN/GGT5/SL | 19 | FALSE | FALSE |
| robust_down | BP | GO:0000819 | sister chromatid segregation | 33/1829 | 169/10880 | 0.196433607735847 | 0.686311061274374 | 0.63396868846614 | STAG1/ZW10/STAG2/CDK5RAP2/DIS3L2/DUSP1/ANAPC | 33 | FALSE | FALSE |
| robust_down | BP | GO:0031640 | killing of cells of another organism | 9/1829 | 39/10880 | 0.197823072546791 | 0.686311061274374 | 0.63396868846614 | C3/C1R/C1S/C7/CXCL2/PLA2G2A/C4A/FCN3/PIM1 | 9 | FALSE | FALSE |
| robust_down | BP | GO:0032480 | negative regulation of type I interferon production | 9/1829 | 39/10880 | 0.197823072546791 | 0.686311061274374 | 0.63396868846614 | MORC3/PTPRS/GPATCH3/UFD1/RNF125/SIGLEC1/ITCH/ | 9 | FALSE | FALSE |
| robust_down | BP | GO:0048168 | regulation of neuronal synaptic plasticity | 9/1829 | 39/10880 | 0.197823072546791 | 0.686311061274374 | 0.63396868846614 | DBN1/RAC1/FXR2/SHISA6/FMR1/RAB8A/RAB11A/MCTP | 9 | FALSE | FALSE |
| robust_down | BP | GO:0085029 | extracellular matrix assembly | 9/1829 | 39/10880 | 0.197823072546791 | 0.686311061274374 | 0.63396868846614 | FBLN5/TGFBR3/SMAD3/PPARG/SMAD4/RGCC/TGFBR1/[illegible] | 9 | FALSE | FALSE |
| robust_down | BP | GO:0141061 | disruption of cell in another organism | 9/1829 | 39/10880 | 0.197823072546791 | 0.686311061274374 | 0.63396868846614 | C3/C1R/C1S/C7/CXCL2/PLA2G2A/C4A/FCN3/PIM1 | 9 | FALSE | FALSE |
| robust_down | BP | GO:1902930 | regulation of alcohol biosynthetic process | 9/1829 | 39/10880 | 0.197823072546791 | 0.686311061274374 | 0.63396868846614 | SREBF1/PTH1R/GPR146/APOB/BMP2/MBTPS1/LPCAT3/ | 9 | FALSE | FALSE |
| robust_down | BP | GO:0006264 | mitochondrial DNA replication | 4/1829 | 14/10880 | 0.197934582091778 | 0.686311061274374 | 0.63396868846614 | ENDOG/TWNK/METTL4/POLG | 4 | FALSE | FALSE |
| robust_down | BP | GO:0006620 | post-translational protein targeting to endoplasmic re | 4/1829 | 14/10880 | 0.197934582091778 | 0.686311061274374 | 0.63396868846614 | SEC63/UBL4A/BAG6/SGTA | 4 | FALSE | FALSE |
| robust_down | BP | GO:0006925 | inflammatory cell apoptotic process | 4/1829 | 14/10880 | 0.197934582091778 | 0.686311061274374 | 0.63396868846614 | ANXA1/SIRT1/PIK3CB/PLEKHO2 | 4 | FALSE | FALSE |
| robust_down | BP | GO:0010635 | regulation of mitochondrial fusion | 4/1829 | 14/10880 | 0.197934582091778 | 0.686311061274374 | 0.63396868846614 | PID1/VAT1/MIEF1/BNIP3 | 4 | FALSE | FALSE |
| robust_down | BP | GO:0032253 | dense core granule localization | 4/1829 | 14/10880 | 0.197934582091778 | 0.686311061274374 | 0.63396868846614 | CADPS2/UNC13B/SYBU/STXBP3 | 4 | FALSE | FALSE |
| robust_down | BP | GO:0033081 | regulation of T cell differentiation in thymus | 4/1829 | 14/10880 | 0.197934582091778 | 0.686311061274374 | 0.63396868846614 | ADA/SOS1/EGR3/CLPTM1 | 4 | FALSE | FALSE |
| robust_down | BP | GO:0036035 | osteoclast development | 4/1829 | 14/10880 | 0.197934582091778 | 0.686311061274374 | 0.63396868846614 | ANXA2/FAM20C/FBN1/SLC9B2 | 4 | FALSE | FALSE |
| robust_down | BP | GO:0042178 | xenobiotic catabolic process | 4/1829 | 14/10880 | 0.197934582091778 | 0.686311061274374 | 0.63396868846614 | ACSL1/TPMT/GSTM4/PRKCE | 4 | FALSE | FALSE |
| robust_down | BP | GO:0042474 | middle ear morphogenesis | 4/1829 | 14/10880 | 0.197934582091778 | 0.686311061274374 | 0.63396868846614 | MSX1/OSR1/NAGLU/PRKRA | 4 | FALSE | FALSE |
| robust_down | BP | GO:0043217 | myelin maintenance | 4/1829 | 14/10880 | 0.197934582091778 | 0.686311061274374 | 0.63396868846614 | EPB41L3/PLEC/PRX/DEGS1 | 4 | FALSE | FALSE |
| robust_down | BP | GO:0043517 | positive regulation of DNA damage response, signal tran | 4/1829 | 14/10880 | 0.197934582091778 | 0.686311061274374 | 0.63396868846614 | ZNF385A/MSX1/DDX5/SPRED2 | 4 | FALSE | FALSE |
| robust_down | BP | GO:0048385 | regulation of retinoic acid receptor signaling pathway | 4/1829 | 14/10880 | 0.197934582091778 | 0.686311061274374 | 0.63396868846614 | ASXL1/CTBP2/TGIF1/AKR1C3 | 4 | FALSE | FALSE |
| robust_down | BP | GO:0061436 | establishment of skin barrier | 4/1829 | 14/10880 | 0.197934582091778 | 0.686311061274374 | 0.63396868846614 | KLF4/NFKBIZ/PLEC/MET | 4 | FALSE | FALSE |
| robust_down | BP | GO:0070198 | protein localization to chromosome, telomeric region | 4/1829 | 14/10880 | 0.197934582091778 | 0.686311061274374 | 0.63396868846614 | XRCC5/TPP1/GNL3/TNKS2 | 4 | FALSE | FALSE |
| robust_down | BP | GO:0072109 | glomerular mesangium development | 4/1829 | 14/10880 | 0.197934582091778 | 0.686311061274374 | 0.63396868846614 | PDGFRB/GPR4/EGR1/PDGFB | 4 | FALSE | FALSE |
| robust_down | BP | GO:0097186 | amelogenesis | 4/1829 | 14/10880 | 0.197934582091778 | 0.686311061274374 | 0.63396868846614 | SLC4A2/NECTIN1/FAM20C/FAM20A | 4 | FALSE | FALSE |
| robust_down | BP | GO:0098693 | regulation of synaptic vesicle cycle | 4/1829 | 14/10880 | 0.197934582091778 | 0.686311061274374 | 0.63396868846614 | LPAR1/SYN1/PSEN1/ARHGDIA | 4 | FALSE | FALSE |
| robust_down | BP | GO:0098751 | bone cell development | 4/1829 | 14/10880 | 0.197934582091778 | 0.686311061274374 | 0.63396868846614 | ANXA2/FAM20C/FBN1/SLC9B2 | 4 | FALSE | FALSE |
| robust_down | BP | GO:0099638 | endosome to plasma membrane protein transport | 4/1829 | 14/10880 | 0.197934582091778 | 0.686311061274374 | 0.63396868846614 | ARHGAP44/RAB8A/RAB11A/ZDHHC2 | 4 | FALSE | FALSE |
| robust_down | BP | GO:1901658 | glycosyl compound catabolic process | 4/1829 | 14/10880 | 0.197934582091778 | 0.686311061274374 | 0.63396868846614 | DPYD/ADA/GLA/NAGA | 4 | FALSE | FALSE |
| robust_down | BP | GO:1902165 | regulation of intrinsic apoptotic signaling pathway in | 4/1829 | 14/10880 | 0.197934582091778 | 0.686311061274374 | 0.63396868846614 | ZNF385A/KDM1A/SIRT1/HNRNPK | 4 | FALSE | FALSE |
| robust_down | BP | GO:1904862 | inhibitory synapse assembly | 4/1829 | 14/10880 | 0.197934582091778 | 0.686311061274374 | 0.63396868846614 | CLSTN2/NLGN2/PLXNB1/CBLN1 | 4 | FALSE | FALSE |
| robust_down | BP | GO:1905063 | regulation of vascular associated smooth muscle cell diff | 4/1829 | 14/10880 | 0.197934582091778 | 0.686311061274374 | 0.63396868846614 | ENG/NFATC3/PDGFB/CTH | 4 | FALSE | FALSE |
| robust_down | BP | GO:2000671 | regulation of motor neuron apoptotic process | 4/1829 | 14/10880 | 0.197934582091778 | 0.686311061274374 | 0.63396868846614 | ZPR1/VPS54/KCNB1/RHOA | 4 | FALSE | FALSE |
| robust_down | BP | GO:2000767 | positive regulation of cytoplasmic translation | 4/1829 | 14/10880 | 0.197934582091778 | 0.686311061274374 | 0.63396868846614 | DHX9/HNRNPU/SYNCRIP/PABPC1 | 4 | FALSE | FALSE |
| robust_down | BP | GO:0002699 | positive regulation of immune effector process | 29/1829 | 147/10880 | 0.198074428025527 | 0.686311061274374 | 0.63396868846614 | GATA2/BRD2/STAT6/MALT1/C3/EP300/RARA/NFKBIZ/A[illegible] | 29 | FALSE | FALSE |
| robust_down | BP | GO:0008154 | actin polymerization or depolymerization | 29/1829 | 147/10880 | 0.198074428025527 | 0.686311061274374 | 0.63396868846614 | GSN/EPS8/CDC42EP2/CYFIP1/ARHGAP6/BAIAP2/RAC1 | 29 | FALSE | FALSE |
| robust_down | BP | GO:0071456 | cellular response to hypoxia | 23/1829 | 114/10880 | 0.198134825198058 | 0.686311061274374 | 0.63396868846614 | JUND/VASN/ATF4/ENO1/EPAS1/FOS/SIRT1/BNIP3L/NO | 23 | FALSE | FALSE |
| robust_down | BP | GO:1901875 | positive regulation of post-translational protein modifica | 23/1829 | 114/10880 | 0.198134825198058 | 0.686311061274374 | 0.63396868846614 | KDM1A/RPS2/MALT1/BIRC2/BIRC3/NPM1/EGR1/BCL10 | 23 | FALSE | FALSE |
| robust_down | BP | GO:0031122 | cytoplasmic microtubule organization | 13/1829 | 60/10880 | 0.198289978603836 | 0.686311061274374 | 0.63396868846614 | TPPP/DVL1/EZR/TUBG1/RAB11A/PPFIA1/CLIP4/PCM1/ | 13 | FALSE | FALSE |
| robust_down | BP | GO:0042472 | inner ear morphogenesis | 13/1829 | 60/10880 | 0.198289978603836 | 0.686311061274374 | 0.63396868846614 | GATA2/SPRY2/MYO7A/DVL1/TBX3/RAC1/MAFB/NECTIN | 13 | FALSE | FALSE |
| robust_down | BP | GO:0007268 | chemical synaptic transmission | 82/1829 | 446/10880 | 0.198366004307759 | 0.686311061274374 | 0.63396868846614 | PMP22/CADPS2/CLSTN2/NLGN2/CYFIP1/CALHM2/PTPRS | 82 | FALSE | FALSE |
| robust_down | BP | GO:0098916 | anterograde trans-synaptic signaling | 82/1829 | 446/10880 | 0.198366004307759 | 0.686311061274374 | 0.63396868846614 | PMP22/CADPS2/CLSTN2/NLGN2/CYFIP1/CALHM2/PTPRS | 82 | FALSE | FALSE |
| robust_down | BP | GO:0001764 | neuron migration | 27/1829 | 136/10880 | 0.198492782840544 | 0.686311061274374 | 0.63396868846614 | GATA2/WASF2/AXL/LHX6/SHTN1/NEO1/ZMIZ1/RAC1/M | 27 | FALSE | FALSE |
| robust_down | BP | GO:0051260 | protein homooligomerization | 27/1829 | 136/10880 | 0.198492782840544 | 0.686311061274374 | 0.63396868846614 | SCARA5/MCOLN1/ATL3/ACACB/STEAP4/SLC1A5/CRTC2 | 27 | FALSE | FALSE |

| set | ONTOLOGY | ID | Description | GeneRatio | BgRatio | pvalue | p.adjust | qvalue | geneID | Count | contains_NPPA | contains_NPPB |
|---|---|---|---|---|---|---|---|---|---|---|---|---|
| robust_down | BP | GO:0099537 | trans-synaptic signaling | 83/1829 | 452/10880 | 0.200148303174491 | 0.686311061274374 | 0.63396868846614 | PMP22/CADPS2/CLSTN2/NLGN2/CYFIP1/CALHM2/PTPRS | 83 | FALSE | FALSE |
| robust_down | BP | GO:0006638 | neutral lipid metabolic process | 18/1829 | 87/10880 | 0.201063214838635 | 0.686311061274374 | 0.63396868846614 | SREBF1/APOB/C3/LPIN2/DAGLA/ACSL1/FUT1/SIRT1/PC | 18 | FALSE | FALSE |
| robust_down | BP | GO:0120254 | olefinic compound metabolic process | 18/1829 | 87/10880 | 0.201063214838635 | 0.686311061274374 | 0.63396868846614 | ADH1B/AKR1C1/HSD17B4/DAGLA/ACSL1/CACNA1H/BM | 18 | FALSE | FALSE |
| robust_down | BP | GO:0001974 | blood vessel remodeling | 8/1829 | 34/10880 | 0.201170535018964 | 0.686311061274374 | 0.63396868846614 | AXL/CST3/EPAS1/ACVRL1/NPR2/TMBIM1/BCR/RBPJ | 8 | FALSE | FALSE |
| robust_down | BP | GO:0051294 | establishment of spindle orientation | 8/1829 | 34/10880 | 0.201170535018964 | 0.686311061274374 | 0.63396868846614 | GPSM2/SPRY2/ZW10/CDK5RAP2/MCPH1/GPSM1/NDEL1 | 8 | FALSE | FALSE |
| robust_down | BP | GO:0006644 | phospholipid metabolic process | 55/1829 | 293/10880 | 0.201616227148648 | 0.686311061274374 | 0.63396868846614 | SMPD4/IP6K1/PIGH/INPP1/IMPA2/PIP4K2C/MTMR14/S | 55 | FALSE | FALSE |
| robust_down | BP | GO:0032271 | regulation of protein polymerization | 32/1829 | 164/10880 | 0.202041132743163 | 0.686311061274374 | 0.63396868846614 | GSN/EPS8/CDC42EP2/CYFIP1/TPPP/BAIAP2/CDK5RAP2 | 32 | FALSE | FALSE |
| robust_down | BP | GO:1901800 | positive regulation of proteasomal protein catabolic pro | 20/1829 | 98/10880 | 0.202993385846383 | 0.686311061274374 | 0.63396868846614 | NUPR1/RACK1/KEAP1/DVL1/BAG6/ZER1/SIRT1/BBS7/P | 20 | FALSE | FALSE |
| robust_down | BP | GO:0003208 | cardiac ventricle morphogenesis | 12/1829 | 55/10880 | 0.203591902074931 | 0.686311061274374 | 0.63396868846614 | TGFBR3/TGFBR2/MYH6/ENG/GSK3A/NAGLU/SMAD4/TG | 12 | FALSE | FALSE |
| robust_down | BP | GO:0051148 | negative regulation of muscle cell differentiation | 12/1829 | 55/10880 | 0.203591902074931 | 0.686311061274374 | 0.63396868846614 | FOXO4/PTBP1/BMP2/MECP2/MSX1/NFATC3/GSK3A/XB | 12 | FALSE | FALSE |
| robust_down | BP | GO:0001570 | vasculogenesis | 15/1829 | 71/10880 | 0.203656095445874 | 0.686311061274374 | 0.63396868846614 | SOX18/PDGFRB/TGFBR3/SOX17/EMP2/ZMIZ1/TGFBR2/ | 15 | FALSE | FALSE |
| robust_down | BP | GO:0008585 | female gonad development | 15/1829 | 71/10880 | 0.203656095445874 | 0.686311061274374 | 0.63396868846614 | MMP2/NUPR1/EIF2B5/PDGFRA/RAC1/SIRT1/MMP14/N[illegible] | 15 | FALSE | FALSE |
| robust_down | BP | GO:0010874 | regulation of cholesterol efflux | 7/1829 | 29/10880 | 0.203742241461295 | 0.686311061274374 | 0.63396868846614 | PTCH1/PLTP/RXRA/SIRT1/ABCA1/PPARG/ABCG1 | 7 | FALSE | FALSE |
| robust_down | BP | GO:0035459 | vesicle cargo loading | 7/1829 | 29/10880 | 0.203742241461295 | 0.686311061274374 | 0.63396868846614 | PREB/AP3S2/SEC24C/TBC1D20/SEC23B/MIA3/SURF4 | 7 | FALSE | FALSE |
| robust_down | BP | GO:0035909 | aorta morphogenesis | 7/1829 | 29/10880 | 0.203742241461295 | 0.686311061274374 | 0.63396868846614 | HES1/PDGFRB/TGFBR2/ACVRL1/ENG/NAGLU/RBPJ | 7 | FALSE | FALSE |
| robust_down | BP | GO:0045746 | negative regulation of Notch signaling pathway | 7/1829 | 29/10880 | 0.203742241461295 | 0.686311061274374 | 0.63396868846614 | GATA2/CCNC/MMP14/HERC2/SLC35C1/BCL6/NFKBIA | 7 | FALSE | FALSE |
| robust_down | BP | GO:0045920 | negative regulation of exocytosis | 7/1829 | 29/10880 | 0.203742241461295 | 0.686311061274374 | 0.63396868846614 | ANXA1/FMR1/RAP1B/STXBP3/BCR/ATP9A/NCKAP1L | 7 | FALSE | FALSE |
| robust_down | BP | GO:0046686 | response to cadmium ion | 7/1829 | 29/10880 | 0.203742241461295 | 0.686311061274374 | 0.63396868846614 | NPC1/DAXX/MT1E/ABCB1/GOT1/CAT/CYBB | 7 | FALSE | FALSE |
| robust_down | BP | GO:0048246 | macrophage chemotaxis | 7/1829 | 29/10880 | 0.203742241461295 | 0.686311061274374 | 0.63396868846614 | MMP2/CSF1/C3AR1/PTK2/CMKLR1/CORO1C/CCL2 | 7 | FALSE | FALSE |
| robust_down | BP | GO:0051785 | positive regulation of nuclear division | 7/1829 | 29/10880 | 0.203742241461295 | 0.686311061274374 | 0.63396868846614 | PDGFRB/ANAPC5/MSX1/NPR2/PHIP/NSMCE2/PDGFB | 7 | FALSE | FALSE |
| robust_down | BP | GO:0097345 | mitochondrial outer membrane permeabilization | 7/1829 | 29/10880 | 0.203742241461295 | 0.686311061274374 | 0.63396868846614 | SLC25A4/BNIP3L/GSK3A/RHOT1/ACAA2/BNIP3/VDAC2 | 7 | FALSE | FALSE |
| robust_down | BP | GO:1904707 | positive regulation of vascular associated smooth muscle | 7/1829 | 29/10880 | 0.203742241461295 | 0.686311061274374 | 0.63396868846614 | MMP2/FOXJ2/MAP3K5/ADAMTS1/XBP1/PDGFB/RGCC | 7 | FALSE | FALSE |
| robust_down | BP | GO:0002828 | regulation of type 2 immune response | 5/1829 | 19/10880 | 0.20379715733573 | 0.686311061274374 | 0.63396868846614 | STAT6/RARA/ANXA1/IL27RA/BCL6 | 5 | FALSE | FALSE |
| robust_down | BP | GO:0002920 | regulation of humoral immune response | 5/1829 | 19/10880 | 0.20379715733573 | 0.686311061274374 | 0.63396868846614 | SERPING1/C3/CD55/CFH/SPNS2 | 5 | FALSE | FALSE |
| robust_down | BP | GO:0007628 | adult walking behavior | 5/1829 | 19/10880 | 0.20379715733573 | 0.686311061274374 | 0.63396868846614 | OXR1/NPC1/CLN8/ARRB2/ABHD12 | 5 | FALSE | FALSE |
| robust_down | BP | GO:0021952 | central nervous system projection neuron axonogenesis | 5/1829 | 19/10880 | 0.20379715733573 | 0.686311061274374 | 0.63396868846614 | SZT2/TSKU/NR4A2/MYCBP2/FBXO45 | 5 | FALSE | FALSE |
| robust_down | BP | GO:0031639 | plasminogen activation | 5/1829 | 19/10880 | 0.20379715733573 | 0.686311061274374 | 0.63396868846614 | ENO1/ANXA2/ANXA2P2/DHCR24/PLAUR | 5 | FALSE | FALSE |
| robust_down | BP | GO:0032239 | regulation of nucleobase-containing compound transpor | 5/1829 | 19/10880 | 0.20379715733573 | 0.686311061274374 | 0.63396868846614 | NUP153/DHX9/DDX39A/NRDE2/THOC2 | 5 | FALSE | FALSE |
| robust_down | BP | GO:0033233 | regulation of protein sumoylation | 5/1829 | 19/10880 | 0.20379715733573 | 0.686311061274374 | 0.63396868846614 | RELA/EGR1/UBA2/GNL3/HMG20B | 5 | FALSE | FALSE |
| robust_down | BP | GO:0034695 | response to prostaglandin E | 5/1829 | 19/10880 | 0.20379715733573 | 0.686311061274374 | 0.63396868846614 | TGFBR3/GNAQ/AKAP8/PRKCE/ACACA | 5 | FALSE | FALSE |
| robust_down | BP | GO:0043373 | CD4-positive, alpha-beta T cell lineage commitment | 5/1829 | 19/10880 | 0.20379715733573 | 0.686311061274374 | 0.63396868846614 | BRD2/STAT6/EP300/BRD4/SOCS3 | 5 | FALSE | FALSE |
| robust_down | BP | GO:0046033 | AMP metabolic process | 5/1829 | 19/10880 | 0.20379715733573 | 0.686311061274374 | 0.63396868846614 | ADA/ATIC/AK3/AK2/AK1 | 5 | FALSE | FALSE |
| robust_down | BP | GO:0046599 | regulation of centriole replication | 5/1829 | 19/10880 | 0.20379715733573 | 0.686311061274374 | 0.63396868846614 | CDK5RAP2/NPM1/POC1B/CEP76/CEP120 | 5 | FALSE | FALSE |
| robust_down | BP | GO:0050857 | positive regulation of antigen receptor-mediated signal | 5/1829 | 19/10880 | 0.20379715733573 | 0.686311061274374 | 0.63396868846614 | RELA/ADA/BCL10/NECTIN2/UBR2 | 5 | FALSE | FALSE |
| robust_down | BP | GO:1900078 | positive regulation of cellular response to insulin stimulu | 5/1829 | 19/10880 | 0.20379715733573 | 0.686311061274374 | 0.63396868846614 | IRS1/ECHDC3/SIRT1/OSBPL8/ZBTB7B | 5 | FALSE | FALSE |
| robust_down | BP | GO:1904893 | negative regulation of receptor signaling pathway via ST | 5/1829 | 19/10880 | 0.20379715733573 | 0.686311061274374 | 0.63396868846614 | BCL3/HGS/GGNBP2/PPARG/SOCS3 | 5 | FALSE | FALSE |
| robust_down | BP | GO:2000209 | regulation of anoikis | 5/1829 | 19/10880 | 0.20379715733573 | 0.686311061274374 | 0.63396868846614 | TLE1/PTRH2/BRMS1/PTK2/ITGA5 | 5 | FALSE | FALSE |
| robust_down | BP | GO:2000434 | regulation of protein neddylation | 5/1829 | 19/10880 | 0.20379715733573 | 0.686311061274374 | 0.63396868846614 | EPAS1/RPL5/DCUN1D5/DCUN1D3/COPS3 | 5 | FALSE | FALSE |
| robust_down | BP | GO:0090090 | negative regulation of canonical Wnt signaling pathway | 22/1829 | 109/10880 | 0.204045963692557 | 0.686311061274374 | 0.63396868846614 | TMEM88/TLE2/CTNNBIP1/SHISA3/TLE1/SOX17/BMP2/F | 22 | FALSE | FALSE |
| robust_down | BP | GO:0090101 | negative regulation of transmembrane receptor protein | 24/1829 | 120/10880 | 0.204443135892563 | 0.686311061274374 | 0.63396868846614 | SPRY2/VASN/CD109/SKI/LRRC32/ING1/TGFBR3/BMP2 | 24 | FALSE | FALSE |
| robust_down | BP | GO:0003181 | atrioventricular valve morphogenesis | 6/1829 | 24/10880 | 0.204974330157435 | 0.686311061274374 | 0.63396868846614 | BMP2/TGFBR2/OLFM1/NAGLU/SMAD4/HEYL | 6 | FALSE | FALSE |
| robust_down | BP | GO:0010573 | vascular endothelial growth factor production | 6/1829 | 24/10880 | 0.204974330157435 | 0.686311061274374 | 0.63396868846614 | RELA/C3/ATF4/NDRG2/C3AR1/RORA | 6 | FALSE | FALSE |
| robust_down | BP | GO:0019098 | reproductive behavior | 6/1829 | 24/10880 | 0.204974330157435 | 0.686311061274374 | 0.63396868846614 | ADA/SERPINA5/THRA/NCOA1/CREBRF/MBD2 | 6 | FALSE | FALSE |
| robust_down | BP | GO:0035872 | nucleotide-binding domain, leucine rich repeat containi | 6/1829 | 24/10880 | 0.204974330157435 | 0.686311061274374 | 0.63396868846614 | RELA/BIRC2/BIRC3/ITCH/TLR4/NFKBIA | 6 | FALSE | FALSE |
| robust_down | BP | GO:0042759 | long-chain fatty acid biosynthetic process | 6/1829 | 24/10880 | 0.204974330157435 | 0.686311061274374 | 0.63396868846614 | HSD17B4/TMEM135/GSTM4/ACOX1/QKI/FADS1 | 6 | FALSE | FALSE |
| robust_down | BP | GO:0046471 | phosphatidylglycerol metabolic process | 6/1829 | 24/10880 | 0.204974330157435 | 0.686311061274374 | 0.63396868846614 | SERAC1/HADHA/MECP2/PLA2G2A/PLA2G5/PTPMT1 | 6 | FALSE | FALSE |
| robust_down | BP | GO:0071480 | cellular response to gamma radiation | 6/1829 | 24/10880 | 0.204974330157435 | 0.686311061274374 | 0.63396868846614 | KDM1A/WRN/EGR1/XRCC5/TLK2/ELK1 | 6 | FALSE | FALSE |
| robust_down | BP | GO:0090382 | phagosome maturation | 6/1829 | 24/10880 | 0.204974330157435 | 0.686311061274374 | 0.63396868846614 | MYO7A/MCOLN1/SLC4A7/SYT7/RAB32/PLA2G5 | 6 | FALSE | FALSE |
| robust_down | BP | GO:1901186 | positive regulation of ERBB signaling pathway | 6/1829 | 24/10880 | 0.204974330157435 | 0.686311061274374 | 0.63396868846614 | SPRY2/SOS1/PLAUR/SHKBP1/ADAM17/RBPJ | 6 | FALSE | FALSE |
| robust_down | BP | GO:1905476 | negative regulation of protein localization to membrane | 6/1829 | 24/10880 | 0.204974330157435 | 0.686311061274374 | 0.63396868846614 | PID1/WNK3/PPP2R5A/TMBIM1/PPFIA1/RHOQ | 6 | FALSE | FALSE |
| robust_down | BP | GO:2000737 | negative regulation of stem cell differentiation | 6/1829 | 24/10880 | 0.204974330157435 | 0.686311061274374 | 0.63396868846614 | ZFP36L2/CDK13/HES1/TBX3/HNRNPU/HSPA9 | 6 | FALSE | FALSE |
| robust_down | BP | GO:0006260 | DNA replication | 43/1829 | 226/10880 | 0.206968442277212 | 0.692413285408874 | 0.63960551883296 | BRPF3/EGFR/WRN/RBBP8/JADE3/POLE/JADE2/REV1/P | 43 | FALSE | FALSE |
| robust_down | BP | GO:0046660 | female sex differentiation | 17/1829 | 82/10880 | 0.207065568176805 | 0.692413285408874 | 0.63960551883296 | MMP2/NUPR1/AXL/EIF2B5/PDGFRA/TBX3/RAC1/SIRT1 | 17 | FALSE | FALSE |
| robust_down | BP | GO:0051047 | positive regulation of secretion | 38/1829 | 198/10880 | 0.207361025949864 | 0.692951599688489 | 0.64010277789971 | CADPS2/GATA2/NEGR1/NLGN2/IRS2/DOC2B/RPH3AL/PT | 38 | FALSE | FALSE |
| robust_down | BP | GO:0043536 | positive regulation of blood vessel endothelial cell migra | 11/1829 | 50/10880 | 0.20897507501838 | 0.695829969689051 | 0.642761625406537 | GATA2/SP1/TGFBR3/ANXA1/SIRT1/AKT3/JCAD/PDPK1/ | 11 | FALSE | FALSE |
| robust_down | BP | GO:0061371 | determination of heart left/right asymmetry | 11/1829 | 50/10880 | 0.20897507501838 | 0.695829969689051 | 0.642761625406537 | SOX18/SOX17/DVL1/TBX3/TGFBR2/SMAD3/BBS7/PKD2 | 11 | FALSE | FALSE |
| robust_down | BP | GO:0110053 | regulation of actin filament organization | 41/1829 | 215/10880 | 0.209067769246544 | 0.695829969689051 | 0.642761625406537 | GSN/WASF2/EPS8/CDC42EP2/CYFIP1/CORO2B/LPAR1/A | 41 | FALSE | FALSE |
| robust_down | BP | GO:0007044 | cell-substrate junction assembly | 19/1829 | 93/10880 | 0.20912251462266 | 0.695829969689051 | 0.642761625406537 | CORO2B/TEK/ARHGAP6/APOD/RAC1/ITGB4/STON1/AC | 19 | FALSE | FALSE |
| robust_down | BP | GO:0097696 | cell surface receptor signaling pathway via STAT | 19/1829 | 93/10880 | 0.20912251462266 | 0.695829969689051 | 0.642761625406537 | BRD2/STAT6/HES1/EP300/IL15RA/BCL3/HGS/GGNBP2/ | 19 | FALSE | FALSE |
| robust_down | BP | GO:0042692 | muscle cell differentiation | 61/1829 | 328/10880 | 0.209154195799689 | 0.695829969689051 | 0.642761625406537 | KDM1A/ADAMTS5/SKI/HES1/SYNE1/MAML1/NACA/FOX | 61 | FALSE | FALSE |
| robust_down | BP | GO:0060326 | cell chemotaxis | 36/1829 | 187/10880 | 0.209167596166959 | 0.695829969689051 | 0.642761625406537 | MMP2/C3/LPAR1/VCAM1/CSF1/PDGFRB/PDGFRA/ANXA | 36 | FALSE | FALSE |
| robust_down | BP | GO:0003333 | amino acid transmembrane transport | 14/1829 | 66/10880 | 0.20959553668872 | 0.69635448133912 | 0.643246134518574 | SLC1A5/SLC7A6/SLC25A13/SLC1A1/LRRC8A/CLN8/PSEN | 14 | FALSE | FALSE |

| set | ONTOLOGY | ID | Description | GeneRatio | BgRatio | pvalue | p.adjust | qvalue | geneID | Count | contains_NPPA | contains_NPPB |
|---|---|---|---|---|---|---|---|---|---|---|---|---|
| robust_down | BP | GO:0140029 | exocytic process | 14/1829 | 66/10880 | 0.20959553668872 | 0.69635448133912 | 0.643246134518574 | CADPS2/DOC2B/RPH3AL/UNC13B/NAPA/SYT7/STXBP5/ | 14 | FALSE | FALSE |
| robust_down | BP | GO:0031345 | negative regulation of cell projection organization | 27/1829 | 137/10880 | 0.209866919060001 | 0.696806851750119 | 0.643664004333508 | PMP22/SPRY2/HES1/PTPRS/LPAR1/IL15RA/CERS2/RGM | 27 | FALSE | FALSE |
| robust_down | BP | GO:0006661 | phosphatidylinositol biosynthetic process | 21/1829 | 104/10880 | 0.210211431114112 | 0.697351254492569 | 0.644166887518849 | IP6K1/PIGH/INPP1/IMPA2/PIP4K2C/MTMR14/PIK3R4/V | 21 | FALSE | FALSE |
| robust_down | BP | GO:0051258 | protein polymerization | 44/1829 | 232/10880 | 0.210301542689977 | 0.697351254492569 | 0.644166887518849 | GSN/EPS8/CDC42EP2/CYFIP1/SSNA1/TPPP/ARHGAP6/ | 44 | FALSE | FALSE |
| robust_down | BP | GO:0031349 | positive regulation of defense response | 69/1829 | 374/10880 | 0.212608461007712 | 0.704547523840991 | 0.650814324370875 | PEPD/RELA/NUPR1/C3/PTPRS/CREBBP/BIRC2/GPATCH3 | 69 | FALSE | FALSE |
| robust_down | BP | GO:0051259 | protein complex oligomerization | 37/1829 | 193/10880 | 0.213131283379156 | 0.705826158902821 | 0.651995442728009 | SCARA5/MCOLN1/ATL3/EP300/ACACB/STEAP4/SLC1A5 | 37 | FALSE | FALSE |
| robust_down | BP | GO:0048857 | neural nucleus development | 10/1829 | 45/10880 | 0.214396587929754 | 0.708372212965654 | 0.654347318788378 | RAD1/NDRG2/GLUD1/ACTB/G6PD/LARGE1/YWHAE/SEC | 10 | FALSE | FALSE |
| robust_down | BP | GO:1903317 | regulation of protein maturation | 10/1829 | 45/10880 | 0.214396587929754 | 0.708372212965654 | 0.654347318788378 | GSN/GAS1/ENO1/ANXA2/ANXA2P2/MMP14/FURIN/PLA | 10 | FALSE | FALSE |
| robust_down | BP | GO:0050679 | positive regulation of epithelial cell proliferation | 28/1829 | 143/10880 | 0.215143153472111 | 0.708372212965654 | 0.654347318788378 | GATA2/EGFR/IRS2/SP1/TEK/AREG/AGTR1/ACVRL1/SIR | 28 | FALSE | FALSE |
| robust_down | BP | GO:0034446 | substrate adhesion-dependent cell spreading | 18/1829 | 88/10880 | 0.215524279114762 | 0.708372212965654 | 0.654347318788378 | AXL/LIMS2/TEK/LAMA5/RAC1/GSK3A/LAMB1/PTK2/CO | 18 | FALSE | FALSE |
| robust_down | BP | GO:0007422 | peripheral nervous system development | 13/1829 | 61/10880 | 0.215755440052981 | 0.708372212965654 | 0.654347318788378 | PMP22/RELA/SKI/VCAM1/ITGB4/RAF1/NGF/PLEC/PARD | 13 | FALSE | FALSE |
| robust_down | BP | GO:0007626 | locomotory behavior | 26/1829 | 132/10880 | 0.216126390338262 | 0.708372212965654 | 0.654347318788378 | NEGR1/ZNF385A/EPS8/NLGN2/OXR1/PDE1B/NPC1/EGR | 26 | FALSE | FALSE |
| robust_down | BP | GO:0008217 | regulation of blood pressure | 24/1829 | 121/10880 | 0.216779929191411 | 0.708372212965654 | 0.654347318788378 | ACSM3/CORO2B/EMP2/AGTR1/ACVRL1/MYH6/SMAD3/ | 24 | FALSE | FALSE |
| robust_down | BP | GO:0006006 | glucose metabolic process | 31/1829 | 160/10880 | 0.218624474214317 | 0.708372212965654 | 0.654347318788378 | IRS1/ZFP92/KBTBD2/IRS2/EP300/ATF4/ACACB/ENO1/C | 31 | FALSE | FALSE |
| robust_down | BP | GO:0009314 | response to radiation | 59/1829 | 318/10880 | 0.21948378021841 | 0.708372212965654 | 0.654347318788378 | NMT2/GPSM2/MMP2/RELA/JUND/EGFR/KDM1A/THBD/ | 59 | FALSE | FALSE |
| robust_down | BP | GO:0040013 | negative regulation of locomotion | 47/1829 | 250/10880 | 0.219784016683688 | 0.708372212965654 | 0.654347318788378 | DCN/KLF4/JUP/ADAM15/ING1/ADA/PTPN23/TGFBR3/S | 47 | FALSE | FALSE |
| robust_down | BP | GO:0030838 | positive regulation of actin filament polymerization | 9/1829 | 40/10880 | 0.219785381730366 | 0.708372212965654 | 0.654347318788378 | CDC42EP2/BAIAP2/RAC1/NCK1/NCK2/CDC42EP4/PRKCE | 9 | FALSE | FALSE |
| robust_down | BP | GO:0042158 | lipoprotein biosynthetic process | 9/1829 | 40/10880 | 0.219785381730366 | 0.708372212965654 | 0.654347318788378 | NMT2/APOB/GLUL/PORCN/ABCA1/ZDHHC20/ZDHHC2/S | 9 | FALSE | FALSE |
| robust_down | BP | GO:0042181 | ketone biosynthetic process | 9/1829 | 40/10880 | 0.219785381730366 | 0.708372212965654 | 0.654347318788378 | UBIAD1/ADCK2/CACNA1H/BMP2/EGR1/COQ8A/PDSS2/A | 9 | FALSE | FALSE |
| robust_down | BP | GO:0046324 | regulation of D-glucose import | 9/1829 | 40/10880 | 0.219785381730366 | 0.708372212965654 | 0.654347318788378 | PID1/IRS1/IRS2/KLF15/GSK3A/STXBP3/OSBPL8/RHOQ/ | 9 | FALSE | FALSE |
| robust_down | BP | GO:0051306 | mitotic sister chromatid separation | 9/1829 | 40/10880 | 0.219785381730366 | 0.708372212965654 | 0.654347318788378 | ZW10/CDK5RAP2/DIS3L2/DUSP1/ANAPC5/MAD2L2/NSM | 9 | FALSE | FALSE |
| robust_down | BP | GO:0061082 | myeloid leukocyte cytokine production | 9/1829 | 40/10880 | 0.219785381730366 | 0.708372212965654 | 0.654347318788378 | AXL/BCL10/SIRT1/LITAF/TLR4/BCL6/TICAM1/MAVS/CD3 | 9 | FALSE | FALSE |
| robust_down | BP | GO:0035270 | endocrine system development | 15/1829 | 72/10880 | 0.219861249777458 | 0.708372212965654 | 0.654347318788378 | GATA2/HES1/PBX1/PDGFRA/BMP2/THRA/RAF1/RHEB/S | 15 | FALSE | FALSE |
| robust_down | BP | GO:0006606 | protein import into nucleus | 29/1829 | 149/10880 | 0.220188393852384 | 0.708372212965654 | 0.654347318788378 | JUP/EP300/POM121/ING1/IPO8/NPM1/PPP3CA/APOD/ | 29 | FALSE | FALSE |
| robust_down | BP | GO:2001242 | regulation of intrinsic apoptotic signaling pathway | 29/1829 | 149/10880 | 0.220188393852384 | 0.708372212965654 | 0.654347318788378 | MMP2/ZNF385A/NUPR1/RACK1/KDM1A/ATF4/ENO1/SN | 29 | FALSE | FALSE |
| robust_down | BP | GO:0031032 | actomyosin structure organization | 34/1829 | 177/10880 | 0.221176680969916 | 0.708372212965654 | 0.654347318788378 | WASF2/CORO2B/LPAR1/ARHGAP6/PDGFRB/SORBS3/PD | 34 | FALSE | FALSE |
| robust_down | BP | GO:0001763 | morphogenesis of a branching structure | 27/1829 | 138/10880 | 0.221550515095742 | 0.708372212965654 | 0.654347318788378 | SPRY2/PTCH1/CTNNBIP1/CTSH/PBX1/LAMA5/CSF1/LG | 27 | FALSE | FALSE |
| robust_down | BP | GO:0033059 | cellular pigmentation | 12/1829 | 56/10880 | 0.222141222624722 | 0.708372212965654 | 0.654347318788378 | MYO7A/MLPH/ANKRD27/AP3S2/BBS7/LYST/RAB32/RAB | 12 | FALSE | FALSE |
| robust_down | BP | GO:0034394 | protein localization to cell surface | 12/1829 | 56/10880 | 0.222141222624722 | 0.708372212965654 | 0.654347318788378 | NLGN2/FBLN5/EMP2/PTPRU/KCNAB2/RAB11A/STX3/GP | 12 | FALSE | FALSE |
| robust_down | BP | GO:0072091 | regulation of stem cell proliferation | 12/1829 | 56/10880 | 0.222141222624722 | 0.708372212965654 | 0.654347318788378 | KDM1A/SOX18/PTCH1/CD109/PBX1/SOX17/TBX3/TGFB | 12 | FALSE | FALSE |
| robust_down | BP | GO:0001932 | regulation of protein phosphorylation | 54/1829 | 290/10880 | 0.22271621977189 | 0.708372212965654 | 0.654347318788378 | GPRC5A/MUSK/RACK1/SPRY2/EGFR/PTPN13/SASH1/HES | 54 | FALSE | FALSE |
| robust_down | BP | GO:0019318 | hexose metabolic process | 37/1829 | 194/10880 | 0.223011310897309 | 0.708372212965654 | 0.654347318788378 | IRS1/ZFP92/KBTBD2/IRS2/EP300/ATF4/ACACB/ENO1/ | 37 | FALSE | FALSE |
| robust_down | BP | GO:0051384 | response to glucocorticoid | 19/1829 | 94/10880 | 0.223385118388762 | 0.708372212965654 | 0.654347318788378 | ZFP36L2/SERPINF1/AREG/ANXA1/DUSP1/FOS/PCK2/ET | 19 | FALSE | FALSE |
| robust_down | BP | GO:0050728 | negative regulation of inflammatory response | 21/1829 | 105/10880 | 0.223702980937782 | 0.708372212965654 | 0.654347318788378 | KLF4/TEK/ADA/TNFRSF1B/ELF4/PRKCD/SMAD3/LDLR/FU | 21 | FALSE | FALSE |
| robust_down | BP | GO:0009126 | purine nucleoside monophosphate metabolic process | 8/1829 | 35/10880 | 0.225022066408632 | 0.708372212965654 | 0.654347318788378 | ADA/ATIC/CASK/GMPS/AK3/AK2/AK1/IMPDH1 | 8 | FALSE | FALSE |
| robust_down | BP | GO:0009395 | phospholipid catabolic process | 8/1829 | 35/10880 | 0.225022066408632 | 0.708372212965654 | 0.654347318788378 | SMPD4/PRKCD/ETNPPL/LDLR/PRDX6/SMPD2/ABHD12/P | 8 | FALSE | FALSE |
| robust_down | BP | GO:0021762 | substantia nigra development | 8/1829 | 35/10880 | 0.225022066408632 | 0.708372212965654 | 0.654347318788378 | RAD1/NDRG2/GLUD1/ACTB/G6PD/YWHAE/SEC16A/RHO | 8 | FALSE | FALSE |
| robust_down | BP | GO:0033047 | regulation of mitotic sister chromatid segregation | 8/1829 | 35/10880 | 0.225022066408632 | 0.708372212965654 | 0.654347318788378 | ZW10/CDK5RAP2/DUSP1/SIRT1/MAD2L2/HNRNPU/IK/S | 8 | FALSE | FALSE |
| robust_down | BP | GO:0060119 | inner ear receptor cell development | 8/1829 | 35/10880 | 0.225022066408632 | 0.708372212965654 | 0.654347318788378 | MYO7A/HES1/CECR2/TSKU/SLC4A7/RAC1/NAGLU/TRIOB | 8 | FALSE | FALSE |
| robust_down | BP | GO:0002065 | columnar/cuboidal epithelial cell differentiation | 14/1829 | 67/10880 | 0.226694497197138 | 0.708372212965654 | 0.654347318788378 | GATA2/HES1/BMP2/RARA/CEP152/GPAT4/MSX1/DLG5/ | 14 | FALSE | FALSE |
| robust_down | BP | GO:0003170 | heart valve development | 14/1829 | 67/10880 | 0.226694497197138 | 0.708372212965654 | 0.654347318788378 | ADAMTS5/TNFRSF1B/SNAI1/BMP2/TGFBR2/FAM114A1/ | 14 | FALSE | FALSE |
| robust_down | BP | GO:0033673 | negative regulation of kinase activity | 14/1829 | 67/10880 | 0.226694497197138 | 0.708372212965654 | 0.654347318788378 | GPRC5A/NPM1/DEPTOR/DUSP1/ZFYVE28/ERRFI1/HNRN | 14 | FALSE | FALSE |
| robust_down | BP | GO:0140056 | organelle localization by membrane tethering | 14/1829 | 67/10880 | 0.226694497197138 | 0.708372212965654 | 0.654347318788378 | STX5/UNC13B/STX8/ATP2A2/RAB8A/RAB11A/STXBP3/S | 14 | FALSE | FALSE |
| robust_down | BP | GO:0021915 | neural tube development | 26/1829 | 133/10880 | 0.228225869796464 | 0.708372212965654 | 0.654347318788378 | BRD2/WDR19/PTCH1/SKI/HES1/CECR2/GPR161/SOX17/ | 26 | FALSE | FALSE |
| robust_down | BP | GO:0001977 | renal system process involved in regulation of blood vo | 3/1829 | 10/10880 | 0.228739321213336 | 0.708372212965654 | 0.654347318788378 | CORO2B/EMP2/PDGFB | 3 | FALSE | FALSE |
| robust_down | BP | GO:0002328 | pro-B cell differentiation | 3/1829 | 10/10880 | 0.228739321213336 | 0.708372212965654 | 0.654347318788378 | HES1/SOS1/LIG4 | 3 | FALSE | FALSE |
| robust_down | BP | GO:0002544 | chronic inflammatory response | 3/1829 | 10/10880 | 0.228739321213336 | 0.708372212965654 | 0.654347318788378 | VCAM1/NFKBIZ/CEBPB | 3 | FALSE | FALSE |
| robust_down | BP | GO:0002689 | negative regulation of leukocyte chemotaxis | 3/1829 | 10/10880 | 0.228739321213336 | 0.708372212965654 | 0.654347318788378 | DUSP1/DPP4/CCL2 | 3 | FALSE | FALSE |
| robust_down | BP | GO:0006013 | mannose metabolic process | 3/1829 | 10/10880 | 0.228739321213336 | 0.708372212965654 | 0.654347318788378 | MAN2B1/MAN2A2/MAN2A1 | 3 | FALSE | FALSE |
| robust_down | BP | GO:0006048 | UDP-N-acetylglucosamine biosynthetic process | 3/1829 | 10/10880 | 0.228739321213336 | 0.708372212965654 | 0.654347318788378 | UAP1/GFPT2/GNPDA2 | 3 | FALSE | FALSE |
| robust_down | BP | GO:0007175 | negative regulation of epidermal growth factor-activated | 3/1829 | 10/10880 | 0.228739321213336 | 0.708372212965654 | 0.654347318788378 | GPRC5A/ZFYVE28/ERRFI1 | 3 | FALSE | FALSE |
| robust_down | BP | GO:0007176 | regulation of epidermal growth factor-activated recepto | 3/1829 | 10/10880 | 0.228739321213336 | 0.708372212965654 | 0.654347318788378 | GPRC5A/ZFYVE28/ERRFI1 | 3 | FALSE | FALSE |
| robust_down | BP | GO:0009143 | nucleoside triphosphate catabolic process | 3/1829 | 10/10880 | 0.228739321213336 | 0.708372212965654 | 0.654347318788378 | ADA/SMPDL3A/SAMHD1 | 3 | FALSE | FALSE |
| robust_down | BP | GO:0010737 | protein kinase A signaling | 3/1829 | 10/10880 | 0.228739321213336 | 0.708372212965654 | 0.654347318788378 | AKAP12/EZR/FBN1 | 3 | FALSE | FALSE |
| robust_down | BP | GO:0014733 | regulation of skeletal muscle adaptation | 3/1829 | 10/10880 | 0.228739321213336 | 0.708372212965654 | 0.654347318788378 | PPP3CA/GTF2IRD1/ATP2A2 | 3 | FALSE | FALSE |
| robust_down | BP | GO:0019065 | receptor-mediated endocytosis of virus by host cell | 3/1829 | 10/10880 | 0.228739321213336 | 0.708372212965654 | 0.654347318788378 | DPP4/EPS15/SIGLEC1 | 3 | FALSE | FALSE |
| robust_down | BP | GO:0021859 | pyramidal neuron differentiation | 3/1829 | 10/10880 | 0.228739321213336 | 0.708372212965654 | 0.654347318788378 | ZMIZ1/OGDH/BCL6 | 3 | FALSE | FALSE |
| robust_down | BP | GO:0031630 | regulation of synaptic vesicle fusion to presynaptic act | 3/1829 | 10/10880 | 0.228739321213336 | 0.708372212965654 | 0.654347318788378 | DOC2B/RPH3AL/SYT7 | 3 | FALSE | FALSE |
| robust_down | BP | GO:0031943 | regulation of glucocorticoid metabolic process | 3/1829 | 10/10880 | 0.228739321213336 | 0.708372212965654 | 0.654347318788378 | BMP2/ATP1A1/NR5A2 | 3 | FALSE | FALSE |
| robust_down | BP | GO:0032025 | response to cobalt ion | 3/1829 | 10/10880 | 0.228739321213336 | 0.708372212965654 | 0.654347318788378 | SERPINF1/BNIP3/ALAS1 | 3 | FALSE | FALSE |
| robust_down | BP | GO:0032634 | interleukin-5 production | 3/1829 | 10/10880 | 0.228739321213336 | 0.708372212965654 | 0.654347318788378 | RARA/IL1RL1/TNFRSF21 | 3 | FALSE | FALSE |
| robust_down | BP | GO:0032674 | regulation of interleukin-5 production | 3/1829 | 10/10880 | 0.228739321213336 | 0.708372212965654 | 0.654347318788378 | RARA/IL1RL1/TNFRSF21 | 3 | FALSE | FALSE |

| set | ONTOLOGY | ID | Description | GeneRatio | BgRatio | pvalue | p.adjust | qvalue | geneID | Count | contains_NPPA | contains_NPPB |
|---|---|---|---|---|---|---|---|---|---|---|---|---|
| robust_down | BP | GO:0032693 | negative regulation of interleukin-10 production | 3/1829 | 10/10880 | 0.228739321213336 | 0.708372212965654 | 0.654347318788378 | VSIR/TNFRSF21/TRIB2 | 3 | FALSE | FALSE |
| robust_down | BP | GO:0033189 | response to vitamin A | 3/1829 | 10/10880 | 0.228739321213336 | 0.708372212965654 | 0.654347318788378 | RARA/ABCB1/CAT | 3 | FALSE | FALSE |
| robust_down | BP | GO:0035907 | dorsal aorta development | 3/1829 | 10/10880 | 0.228739321213336 | 0.708372212965654 | 0.654347318788378 | ACVRL1/ENG/RBPJ | 3 | FALSE | FALSE |
| robust_down | BP | GO:0036006 | cellular response to macrophage colony-stimulating fact | 3/1829 | 10/10880 | 0.228739321213336 | 0.708372212965654 | 0.654347318788378 | CSF1/PDE1B/TLR4 | 3 | FALSE | FALSE |
| robust_down | BP | GO:0042276 | error-prone translesion synthesis | 3/1829 | 10/10880 | 0.228739321213336 | 0.708372212965654 | 0.654347318788378 | REV1/USP1/MAD2L2 | 3 | FALSE | FALSE |
| robust_down | BP | GO:0043476 | pigment accumulation | 3/1829 | 10/10880 | 0.228739321213336 | 0.708372212965654 | 0.654347318788378 | ANKRD27/RAB32/CD63 | 3 | FALSE | FALSE |
| robust_down | BP | GO:0043482 | cellular pigment accumulation | 3/1829 | 10/10880 | 0.228739321213336 | 0.708372212965654 | 0.654347318788378 | ANKRD27/RAB32/CD63 | 3 | FALSE | FALSE |
| robust_down | BP | GO:0044829 | host-mediated activation of viral genome replication | 3/1829 | 10/10880 | 0.228739321213336 | 0.708372212965654 | 0.654347318788378 | YTHDC2/TBC1D20/STOM | 3 | FALSE | FALSE |
| robust_down | BP | GO:0045348 | positive regulation of MHC class II biosynthetic process | 3/1829 | 10/10880 | 0.228739321213336 | 0.708372212965654 | 0.654347318788378 | SIRT1/XBP1/TLR4 | 3 | FALSE | FALSE |
| robust_down | BP | GO:0051292 | nuclear pore complex assembly | 3/1829 | 10/10880 | 0.228739321213336 | 0.708372212965654 | 0.654347318788378 | AHCTF1/NUP205/NUP153 | 3 | FALSE | FALSE |
| robust_down | BP | GO:0051764 | actin crosslink formation | 3/1829 | 10/10880 | 0.228739321213336 | 0.708372212965654 | 0.654347318788378 | EPS8/BAIAP2/FLNA | 3 | FALSE | FALSE |
| robust_down | BP | GO:0051782 | negative regulation of cell division | 3/1829 | 10/10880 | 0.228739321213336 | 0.708372212965654 | 0.654347318788378 | PTCH1/SUSD2/E2F8 | 3 | FALSE | FALSE |
| robust_down | BP | GO:0060019 | radial glial cell differentiation | 3/1829 | 10/10880 | 0.228739321213336 | 0.708372212965654 | 0.654347318788378 | HES1/CCDC85C/RHOA | 3 | FALSE | FALSE |
| robust_down | BP | GO:0060623 | regulation of chromosome condensation | 3/1829 | 10/10880 | 0.228739321213336 | 0.708372212965654 | 0.654347318788378 | MCPH1/BAZ1B/NCAPD3 | 3 | FALSE | FALSE |
| robust_down | BP | GO:0070254 | mucus secretion | 3/1829 | 10/10880 | 0.228739321213336 | 0.708372212965654 | 0.654347318788378 | ADA/PRKCE/VAMP8 | 3 | FALSE | FALSE |
| robust_down | BP | GO:0070914 | UV-damage excision repair | 3/1829 | 10/10880 | 0.228739321213336 | 0.708372212965654 | 0.654347318788378 | SIRT1/INO80/CUL4B | 3 | FALSE | FALSE |
| robust_down | BP | GO:0072110 | glomerular mesangial cell proliferation | 3/1829 | 10/10880 | 0.228739321213336 | 0.708372212965654 | 0.654347318788378 | PDGFRB/EGR1/PDGFB | 3 | FALSE | FALSE |
| robust_down | BP | GO:0072683 | T cell extravasation | 3/1829 | 10/10880 | 0.228739321213336 | 0.708372212965654 | 0.654347318788378 | ICAM1/IL27RA/CCL2 | 3 | FALSE | FALSE |
| robust_down | BP | GO:0090042 | tubulin deacetylation | 3/1829 | 10/10880 | 0.228739321213336 | 0.708372212965654 | 0.654347318788378 | EP300/TPPP/FLNA | 3 | FALSE | FALSE |
| robust_down | BP | GO:0090160 | Golgi to lysosome transport | 3/1829 | 10/10880 | 0.228739321213336 | 0.708372212965654 | 0.654347318788378 | RBSN/ANKFY1/CCDC91 | 3 | FALSE | FALSE |
| robust_down | BP | GO:0090235 | regulation of metaphase plate congression | 3/1829 | 10/10880 | 0.228739321213336 | 0.708372212965654 | 0.654347318788378 | SIRT1/HNRNPU/DYNC1H1 | 3 | FALSE | FALSE |
| robust_down | BP | GO:0090311 | regulation of protein deacetylation | 3/1829 | 10/10880 | 0.228739321213336 | 0.708372212965654 | 0.654347318788378 | EP300/TPPP/BRMS1 | 3 | FALSE | FALSE |
| robust_down | BP | GO:1900029 | positive regulation of ruffle assembly | 3/1829 | 10/10880 | 0.228739321213336 | 0.708372212965654 | 0.654347318788378 | EPS8/RAC1/NDEL1 | 3 | FALSE | FALSE |
| robust_down | BP | GO:1900452 | regulation of long-term synaptic depression | 3/1829 | 10/10880 | 0.228739321213336 | 0.708372212965654 | 0.654347318788378 | FMR1/CBLN1/KCNB1 | 3 | FALSE | FALSE |
| robust_down | BP | GO:1900747 | negative regulation of vascular endothelial growth facto | 3/1829 | 10/10880 | 0.228739321213336 | 0.708372212965654 | 0.654347318788378 | DCN/SPRY2/PIK3CB | 3 | FALSE | FALSE |
| robust_down | BP | GO:1901632 | regulation of synaptic vesicle membrane organization | 3/1829 | 10/10880 | 0.228739321213336 | 0.708372212965654 | 0.654347318788378 | DOC2B/RPH3AL/SYT7 | 3 | FALSE | FALSE |
| robust_down | BP | GO:1903108 | regulation of mitochondrial transcription | 3/1829 | 10/10880 | 0.228739321213336 | 0.708372212965654 | 0.654347318788378 | KANSL1/METTL4/MTERF3 | 3 | FALSE | FALSE |
| robust_down | BP | GO:1903861 | positive regulation of dendrite extension | 3/1829 | 10/10880 | 0.228739321213336 | 0.708372212965654 | 0.654347318788378 | CPNE8/ITSN2/RNF157 | 3 | FALSE | FALSE |
| robust_down | BP | GO:1904179 | positive regulation of adipose tissue development | 3/1829 | 10/10880 | 0.228739321213336 | 0.708372212965654 | 0.654347318788378 | NCOA1/SIRT1/PPARG | 3 | FALSE | FALSE |
| robust_down | BP | GO:1904627 | response to phorbol 13-acetate 12-myristate | 3/1829 | 10/10880 | 0.228739321213336 | 0.708372212965654 | 0.654347318788378 | ADAM15/FOS/PRKD1 | 3 | FALSE | FALSE |
| robust_down | BP | GO:1905208 | negative regulation of cardiocyte differentiation | 3/1829 | 10/10880 | 0.228739321213336 | 0.708372212965654 | 0.654347318788378 | EGFR/BMP2/SMAD4 | 3 | FALSE | FALSE |
| robust_down | BP | GO:1990144 | intrinsic apoptotic signaling pathway in response to hypo | 3/1829 | 10/10880 | 0.228739321213336 | 0.708372212965654 | 0.654347318788378 | ENO1/PIK3CB/BNIP3 | 3 | FALSE | FALSE |
| robust_down | BP | GO:2000672 | negative regulation of motor neuron apoptotic process | 3/1829 | 10/10880 | 0.228739321213336 | 0.708372212965654 | 0.654347318788378 | ZPR1/VPS54/RHOA | 3 | FALSE | FALSE |
| robust_down | BP | GO:2001244 | positive regulation of intrinsic apoptotic signaling pathw | 11/1829 | 51/10880 | 0.228754477754137 | 0.708372212965654 | 0.654347318788378 | MMP2/NUPR1/RACK1/SIRT1/MSX1/NCK1/NCK2/PRKRA/ | 11 | FALSE | FALSE |
| robust_down | BP | GO:0030326 | embryonic limb morphogenesis | 16/1829 | 78/10880 | 0.229236800902447 | 0.708372212965654 | 0.654347318788378 | WDR19/PTCH1/SKI/CREBBP/PBX1/TBX3/MSX1/IFT122/ | 16 | FALSE | FALSE |
| robust_down | BP | GO:0035113 | embryonic appendage morphogenesis | 16/1829 | 78/10880 | 0.229236800902447 | 0.708372212965654 | 0.654347318788378 | WDR19/PTCH1/SKI/CREBBP/PBX1/TBX3/MSX1/IFT122/ | 16 | FALSE | FALSE |
| robust_down | BP | GO:0003161 | cardiac conduction system development | 7/1829 | 30/10880 | 0.229899928886912 | 0.708372212965654 | 0.654347318788378 | MAML1/TBX3/MSX1/SMAD5/DSG2/SMAD4/KCNJ8 | 7 | FALSE | FALSE |
| robust_down | BP | GO:0034110 | regulation of homotypic cell-cell adhesion | 7/1829 | 30/10880 | 0.229899928886912 | 0.708372212965654 | 0.654347318788378 | MMRN1/PLPP3/PRKCD/TMX1/CD9/PLAUR/ADGRG1 | 7 | FALSE | FALSE |
| robust_down | BP | GO:0036258 | multivesicular body assembly | 7/1829 | 30/10880 | 0.229899928886912 | 0.708372212965654 | 0.654347318788378 | HGS/VPS37C/IST1/UBAP1/RAB11A/CHMP3/STAM2 | 7 | FALSE | FALSE |
| robust_down | BP | GO:0048546 | digestive tract morphogenesis | 7/1829 | 30/10880 | 0.229899928886912 | 0.708372212965654 | 0.654347318788378 | EGFR/SOX17/PDGFRA/SMAD3/BBS7/NPR2/RBPMS2 | 7 | FALSE | FALSE |
| robust_down | BP | GO:0060765 | regulation of androgen receptor signaling pathway | 7/1829 | 30/10880 | 0.229899928886912 | 0.708372212965654 | 0.654347318788378 | KDM1A/EP300/SIRT1/PKN1/NCOR2/DDX5/HEYL | 7 | FALSE | FALSE |
| robust_down | BP | GO:0120009 | intermembrane lipid transfer | 7/1829 | 30/10880 | 0.229899928886912 | 0.708372212965654 | 0.654347318788378 | PLTP/PITPNC1/TMEM63B/ESYT1/ATG2B/OSBPL8/PRELID | 7 | FALSE | FALSE |
| robust_down | BP | GO:1901798 | positive regulation of signal transduction by p53 class m | 7/1829 | 30/10880 | 0.229899928886912 | 0.708372212965654 | 0.654347318788378 | ZNF385A/MSX1/DDX5/EIF5A/TP53BP1/HEXIM1/SPRED2 | 7 | FALSE | FALSE |
| robust_down | BP | GO:0010562 | positive regulation of phosphorus metabolic process | 42/1829 | 223/10880 | 0.231159446742497 | 0.708372212965654 | 0.654347318788378 | PID1/PTH1R/MUSK/RACK1/SPRY2/EGFR/SASH1/HES1/C | 42 | FALSE | FALSE |
| robust_down | BP | GO:0045937 | positive regulation of phosphate metabolic process | 42/1829 | 223/10880 | 0.231159446742497 | 0.708372212965654 | 0.654347318788378 | PID1/PTH1R/MUSK/RACK1/SPRY2/EGFR/SASH1/HES1/C | 42 | FALSE | FALSE |
| robust_down | BP | GO:0042180 | ketone metabolic process | 29/1829 | 150/10880 | 0.231668201826643 | 0.708372212965654 | 0.654347318788378 | SREBF1/IRS1/AIFM2/IRS2/AKR1C1/UBIAD1/ACACB/AD | 29 | FALSE | FALSE |
| robust_down | BP | GO:0007409 | axonogenesis | 58/1829 | 314/10880 | 0.232821600093618 | 0.708372212965654 | 0.654347318788378 | UST/DCLK1/PTCH1/CYFIP1/PLXNB1/SSNA1/PTPRS/BAI | 58 | FALSE | FALSE |
| robust_down | BP | GO:0016050 | vesicle organization | 58/1829 | 314/10880 | 0.232821600093618 | 0.708372212965654 | 0.654347318788378 | ZNF385A/TOM1/MYO7A/STX5/ATP6V0A1/DOC2B/RPH3 | 58 | FALSE | FALSE |
| robust_down | BP | GO:0061564 | axon development | 65/1829 | 354/10880 | 0.233233955076918 | 0.708372212965654 | 0.654347318788378 | UST/KLF4/MMP2/DCLK1/PTCH1/CYFIP1/PLXNB1/SSNA1 | 65 | FALSE | FALSE |
| robust_down | BP | GO:0002703 | regulation of leukocyte mediated immunity | 27/1829 | 139/10880 | 0.233531429548038 | 0.708372212965654 | 0.654347318788378 | GATA2/STAT6/MALT1/ICAM1/C3/TNFRSF1B/CD55/RIF1/ | 27 | FALSE | FALSE |
| robust_down | BP | GO:0006469 | negative regulation of protein kinase activity | 13/1829 | 62/10880 | 0.233848580267431 | 0.708372212965654 | 0.654347318788378 | GPRC5A/NPM1/DEPTOR/DUSP1/ZFYVE28/ERRFI1/DBND | 13 | FALSE | FALSE |
| robust_down | BP | GO:0006970 | response to osmotic stress | 13/1829 | 62/10880 | 0.233848580267431 | 0.708372212965654 | 0.654347318788378 | WNK3/RAC1/TSC22D3/PKN1/PKD2/LRRC8A/ERRFI1/ABC | 13 | FALSE | FALSE |
| robust_down | BP | GO:1901184 | regulation of ERBB signaling pathway | 13/1829 | 62/10880 | 0.233848580267431 | 0.708372212965654 | 0.654347318788378 | GPRC5A/SPRY2/EGFR/ZFYVE28/PTPN12/PSEN1/SOS1/ER | 13 | FALSE | FALSE |
| robust_down | BP | GO:0002360 | T cell lineage commitment | 6/1829 | 25/10880 | 0.23404348510452 | 0.708372212965654 | 0.654347318788378 | BRD2/STAT6/EP300/BRD4/SOCS3/RHOA | 6 | FALSE | FALSE |
| robust_down | BP | GO:0002548 | monocyte chemotaxis | 6/1829 | 25/10880 | 0.23404348510452 | 0.708372212965654 | 0.654347318788378 | ANXA1/DUSP1/CREB3/PDGFB/CCL2/FLT1 | 6 | FALSE | FALSE |
| robust_down | BP | GO:0015865 | purine nucleotide transport | 6/1829 | 25/10880 | 0.23404348510452 | 0.708372212965654 | 0.654347318788378 | CALHM2/SLC25A4/LRRC8A/LRRC8C/SLC25A24/ABCC4 | 6 | FALSE | FALSE |
| robust_down | BP | GO:0032232 | negative regulation of actin filament bundle assembly | 6/1829 | 25/10880 | 0.23404348510452 | 0.708372212965654 | 0.654347318788378 | WASF2/CORO2B/ARHGAP6/INPP5K/PPFIA1/MET | 6 | FALSE | FALSE |
| robust_down | BP | GO:0032411 | positive regulation of transporter activity | 6/1829 | 25/10880 | 0.23404348510452 | 0.708372212965654 | 0.654347318788378 | WNK3/PRKCD/TCAF1/SGK1/HTT/ACTN4 | 6 | FALSE | FALSE |
| robust_down | BP | GO:0033687 | osteoblast proliferation | 6/1829 | 25/10880 | 0.23404348510452 | 0.708372212965654 | 0.654347318788378 | FBLN5/PLXNB1/BMP2/SMAD3/JUNB/RHOA | 6 | FALSE | FALSE |
| robust_down | BP | GO:0042092 | type 2 immune response | 6/1829 | 25/10880 | 0.23404348510452 | 0.708372212965654 | 0.654347318788378 | STAT6/RARA/ANXA1/BCL3/IL27RA/BCL6 | 6 | FALSE | FALSE |
| robust_down | BP | GO:0045687 | positive regulation of glial cell differentiation | 6/1829 | 25/10880 | 0.23404348510452 | 0.708372212965654 | 0.654347318788378 | RELA/HES1/TNFRSF1B/BMP2/RHEB/QKI | 6 | FALSE | FALSE |
| robust_down | BP | GO:0051385 | response to mineralocorticoid | 6/1829 | 25/10880 | 0.23404348510452 | 0.708372212965654 | 0.654347318788378 | FOS/HCN2/FOXO3/SH3RF1/SGK1/CYBB | 6 | FALSE | FALSE |

| set | ONTOLOGY | ID | Description | GeneRatio | BgRatio | pvalue | p.adjust | qvalue | geneID | Count | contains_NPPA | contains_NPPB |
|---|---|---|---|---|---|---|---|---|---|---|---|---|
| robust_down | BP | GO:0051503 | adenine nucleotide transport | 6/1829 | 25/10880 | 0.23404348510452 | 0.708372212965654 | 0.654347318788378 | CALHM2/SLC25A4/LRRC8A/LRRC8C/SLC25A24/ABCC4 | 6 | FALSE | FALSE |
| robust_down | BP | GO:0061484 | hematopoietic stem cell homeostasis | 6/1829 | 25/10880 | 0.23404348510452 | 0.708372212965654 | 0.654347318788378 | CADPS2/GATA2/UBAP2/P2RY14/OCIAD2/ADGRG1 | 6 | FALSE | FALSE |
| robust_down | BP | GO:0071392 | cellular response to estradiol stimulus | 6/1829 | 25/10880 | 0.23404348510452 | 0.708372212965654 | 0.654347318788378 | MMP2/EGFR/NCOA3/NRIP1/ABCB1/FAM210B | 6 | FALSE | FALSE |
| robust_down | BP | GO:0090205 | positive regulation of cholesterol metabolic process | 6/1829 | 25/10880 | 0.23404348510452 | 0.708372212965654 | 0.654347318788378 | SREBF1/GPR146/AGTR1/MBTPS1/QKI/ABCG1 | 6 | FALSE | FALSE |
| robust_down | BP | GO:1902230 | negative regulation of intrinsic apoptotic signaling pa | 6/1829 | 25/10880 | 0.23404348510452 | 0.708372212965654 | 0.654347318788378 | ZNF385A/KDM1A/SNAI1/TPT1/SIRT1/USP47 | 6 | FALSE | FALSE |
| robust_down | BP | GO:1902473 | regulation of protein localization to synapse | 6/1829 | 25/10880 | 0.23404348510452 | 0.708372212965654 | 0.654347318788378 | NLGN2/DVL1/ARHGAP44/EPB41L3/OLFM1/VPS26B | 6 | FALSE | FALSE |
| robust_down | BP | GO:1902932 | positive regulation of alcohol biosynthetic process | 6/1829 | 25/10880 | 0.23404348510452 | 0.708372212965654 | 0.654347318788378 | SREBF1/PTH1R/GPR146/MBTPS1/QKI/ABCG1 | 6 | FALSE | FALSE |
| robust_down | BP | GO:0007519 | skeletal muscle tissue development | 25/1829 | 128/10880 | 0.235187892439331 | 0.708372212965654 | 0.654347318788378 | NUPR1/SKI/EP300/NACA/PPP3CA/MAFF/HIVEP3/EGR1/ | 25 | FALSE | FALSE |
| robust_down | BP | GO:0000271 | polysaccharide biosynthetic process | 10/1829 | 46/10880 | 0.235589799871349 | 0.708372212965654 | 0.654347318788378 | IRS1/IRS2/NR1D1/GSK3A/PPP1R3F/EPM2A/PDGFB/INPP | 10 | FALSE | FALSE |
| robust_down | BP | GO:0050854 | regulation of antigen receptor-mediated signaling path | 10/1829 | 46/10880 | 0.235589799871349 | 0.708372212965654 | 0.654347318788378 | RELA/MALT1/ADA/BCL10/EZR/CBLB/NCK1/PLCL2/NECTI | 10 | FALSE | FALSE |
| robust_down | BP | GO:0060998 | regulation of dendritic spine development | 10/1829 | 46/10880 | 0.235589799871349 | 0.708372212965654 | 0.654347318788378 | NLGN2/PTPRS/LPAR1/BAIAP2/DBN1/RAC1/DLG5/PSEN | 10 | FALSE | FALSE |
| robust_down | BP | GO:0000463 | maturation of LSU-rRNA from tricistronic rRNA transcrip | 4/1829 | 15/10880 | 0.236332919503766 | 0.708372212965654 | 0.654347318788378 | PAK1IP1/FTSJ3/RPL7L1/WDR12 | 4 | FALSE | FALSE |
| robust_down | BP | GO:0003159 | morphogenesis of an endothelium | 4/1829 | 15/10880 | 0.236332919503766 | 0.708372212965654 | 0.654347318788378 | ACVRL1/RHOB/RHOA/RBPJ | 4 | FALSE | FALSE |
| robust_down | BP | GO:0003417 | growth plate cartilage development | 4/1829 | 15/10880 | 0.236332919503766 | 0.708372212965654 | 0.654347318788378 | RARA/TSKU/TGFBR2/NPR2 | 4 | FALSE | FALSE |
| robust_down | BP | GO:0006658 | phosphatidylserine metabolic process | 4/1829 | 15/10880 | 0.236332919503766 | 0.708372212965654 | 0.654347318788378 | PLA1A/ABHD12/OSBPL8/LPCAT3 | 4 | FALSE | FALSE |
| robust_down | BP | GO:0006999 | nuclear pore organization | 4/1829 | 15/10880 | 0.236332919503766 | 0.708372212965654 | 0.654347318788378 | AHCTF1/NUP205/NUP153/SEH1L | 4 | FALSE | FALSE |
| robust_down | BP | GO:0007289 | spermatid nucleus differentiation | 4/1829 | 15/10880 | 0.236332919503766 | 0.708372212965654 | 0.654347318788378 | EPC1/KDM3A/NECTIN2/AGFG2 | 4 | FALSE | FALSE |
| robust_down | BP | GO:0016114 | terpenoid biosynthetic process | 4/1829 | 15/10880 | 0.236332919503766 | 0.708372212965654 | 0.654347318788378 | LSS/RDH10/AKR1C3/ALDH1A3 | 4 | FALSE | FALSE |
| robust_down | BP | GO:0032252 | secretory granule localization | 4/1829 | 15/10880 | 0.236332919503766 | 0.708372212965654 | 0.654347318788378 | CADPS2/UNC13B/SYBU/STXBP3 | 4 | FALSE | FALSE |
| robust_down | BP | GO:0032332 | positive regulation of chondrocyte differentiation | 4/1829 | 15/10880 | 0.236332919503766 | 0.708372212965654 | 0.654347318788378 | ZNF219/SOX5/ACVRL1/SMAD3 | 4 | FALSE | FALSE |
| robust_down | BP | GO:0034104 | negative regulation of tissue remodeling | 4/1829 | 15/10880 | 0.236332919503766 | 0.708372212965654 | 0.654347318788378 | CST3/PPARG/BCR/CD38 | 4 | FALSE | FALSE |
| robust_down | BP | GO:0036109 | alpha-linolenic acid metabolic process | 4/1829 | 15/10880 | 0.236332919503766 | 0.708372212965654 | 0.654347318788378 | HSD17B4/TMEM135/ACOX1/FADS1 | 4 | FALSE | FALSE |
| robust_down | BP | GO:0043129 | surfactant homeostasis | 4/1829 | 15/10880 | 0.236332919503766 | 0.708372212965654 | 0.654347318788378 | CTSH/EPAS1/TMEM63B/ADGRF5 | 4 | FALSE | FALSE |
| robust_down | BP | GO:0044539 | long-chain fatty acid import into cell | 4/1829 | 15/10880 | 0.236332919503766 | 0.708372212965654 | 0.654347318788378 | IRS2/SLC27A4/ACSL1/CD36 | 4 | FALSE | FALSE |
| robust_down | BP | GO:0046058 | cAMP metabolic process | 4/1829 | 15/10880 | 0.236332919503766 | 0.708372212965654 | 0.654347318788378 | EPHA2/ADCY1/PDE4A/ADCY9 | 4 | FALSE | FALSE |
| robust_down | BP | GO:0046717 | acid secretion | 4/1829 | 15/10880 | 0.236332919503766 | 0.708372212965654 | 0.654347318788378 | ACACB/PTGER3/SGK1/BEST1 | 4 | FALSE | FALSE |
| robust_down | BP | GO:0048143 | astrocyte activation | 4/1829 | 15/10880 | 0.236332919503766 | 0.708372212965654 | 0.654347318788378 | LDLR/PSEN1/NR1D1/NAGLU | 4 | FALSE | FALSE |
| robust_down | BP | GO:0051315 | attachment of mitotic spindle microtubules to kinetocho | 4/1829 | 15/10880 | 0.236332919503766 | 0.708372212965654 | 0.654347318788378 | SIRT1/HNRNPU/SEH1L/CHAMP1 | 4 | FALSE | FALSE |
| robust_down | BP | GO:0061154 | endothelial tube morphogenesis | 4/1829 | 15/10880 | 0.236332919503766 | 0.708372212965654 | 0.654347318788378 | ACVRL1/RHOB/RHOA/RBPJ | 4 | FALSE | FALSE |
| robust_down | BP | GO:0071800 | podosome assembly | 4/1829 | 15/10880 | 0.236332919503766 | 0.708372212965654 | 0.654347318788378 | GSN/FARP2/DBNL/RHOA | 4 | FALSE | FALSE |
| robust_down | BP | GO:0071816 | tail-anchored membrane protein insertion into ER mem | 4/1829 | 15/10880 | 0.236332919503766 | 0.708372212965654 | 0.654347318788378 | UBL4A/BAG6/EMC1/SGTA | 4 | FALSE | FALSE |
| robust_down | BP | GO:1903587 | regulation of blood vessel endothelial cell proliferation | 4/1829 | 15/10880 | 0.236332919503766 | 0.708372212965654 | 0.654347318788378 | GATA2/MMRN2/AGTR1/JCAD | 4 | FALSE | FALSE |
| robust_down | BP | GO:1903830 | magnesium ion transmembrane transport | 4/1829 | 15/10880 | 0.236332919503766 | 0.708372212965654 | 0.654347318788378 | SLC41A3/TRPM7/CNNM2/NIPA2 | 4 | FALSE | FALSE |
| robust_down | BP | GO:1903897 | regulation of PERK-mediated unfolded protein response | 4/1829 | 15/10880 | 0.236332919503766 | 0.708372212965654 | 0.654347318788378 | AKT3/NCK1/NCK2/ATAD3A | 4 | FALSE | FALSE |
| robust_down | BP | GO:0051651 | maintenance of location in cell | 30/1829 | 156/10880 | 0.236397359692719 | 0.708372212965654 | 0.654347318788378 | ARHGAP21/GPSM2/MORC3/MCOLN1/SYNE1/DBN1/AKA | 30 | FALSE | FALSE |
| robust_down | BP | GO:0030518 | nuclear receptor-mediated steroid hormone signaling p | 23/1829 | 117/10880 | 0.236567336466005 | 0.708372212965654 | 0.654347318788378 | KDM1A/RXRA/EP300/ZMIZ1/NCOA1/RWDD1/SIRT1/PKN | 23 | FALSE | FALSE |
| robust_down | BP | GO:0043401 | steroid hormone receptor signaling pathway | 23/1829 | 117/10880 | 0.236567336466005 | 0.708372212965654 | 0.654347318788378 | KDM1A/RXRA/EP300/ZMIZ1/NCOA1/RWDD1/SIRT1/PKN | 23 | FALSE | FALSE |
| robust_down | BP | GO:0032273 | positive regulation of protein polymerization | 15/1829 | 73/10880 | 0.236601626286868 | 0.708372212965654 | 0.654347318788378 | CDC42EP2/TPPP/BAIAP2/CDK5RAP2/AKAP9/RAC1/MECP | 15 | FALSE | FALSE |
| robust_down | BP | GO:0007039 | protein catabolic process in the vacuole | 5/1829 | 20/10880 | 0.236719765326384 | 0.708372212965654 | 0.654347318788378 | CTSH/DPP7/LDLR/TPP1/VPS13A | 5 | FALSE | FALSE |
| robust_down | BP | GO:0032401 | establishment of melanosome localization | 5/1829 | 20/10880 | 0.236719765326384 | 0.708372212965654 | 0.654347318788378 | MLPH/BBS7/RAB11A/DCTN2/MYO5A | 5 | FALSE | FALSE |
| robust_down | BP | GO:0032402 | melanosome transport | 5/1829 | 20/10880 | 0.236719765326384 | 0.708372212965654 | 0.654347318788378 | MLPH/BBS7/RAB11A/DCTN2/MYO5A | 5 | FALSE | FALSE |
| robust_down | BP | GO:0048799 | animal organ maturation | 5/1829 | 20/10880 | 0.236719765326384 | 0.708372212965654 | 0.654347318788378 | PLXNB1/BMP2/RFLNB/EBP/RHOA | 5 | FALSE | FALSE |
| robust_down | BP | GO:0060292 | long-term synaptic depression | 5/1829 | 20/10880 | 0.236719765326384 | 0.708372212965654 | 0.654347318788378 | FMR1/VPS13A/CBLN1/KCNB1/CD38 | 5 | FALSE | FALSE |
| robust_down | BP | GO:0060444 | branching involved in mammary gland duct morphogene | 5/1829 | 20/10880 | 0.236719765326384 | 0.708372212965654 | 0.654347318788378 | CSF1/AREG/TBX3/EPHA2/KDM5B | 5 | FALSE | FALSE |
| robust_down | BP | GO:0072010 | glomerular epithelium development | 5/1829 | 20/10880 | 0.236719765326384 | 0.708372212965654 | 0.654347318788378 | ASXL1/KLF15/CD2AP/MYO1E/IQGAP1 | 5 | FALSE | FALSE |
| robust_down | BP | GO:0090050 | positive regulation of cell migration involved in sproutin | 5/1829 | 20/10880 | 0.236719765326384 | 0.708372212965654 | 0.654347318788378 | GATA2/TGFBR3/ANXA1/AKT3/JCAD | 5 | FALSE | FALSE |
| robust_down | BP | GO:0097049 | motor neuron apoptotic process | 5/1829 | 20/10880 | 0.236719765326384 | 0.708372212965654 | 0.654347318788378 | SLC1A1/ZPR1/VPS54/KCNB1/RHOA | 5 | FALSE | FALSE |
| robust_down | BP | GO:1900407 | regulation of cellular response to oxidative stress | 5/1829 | 20/10880 | 0.236719765326384 | 0.708372212965654 | 0.654347318788378 | AIFM2/FBLN5/OXR1/NCOA7/CD36 | 5 | FALSE | FALSE |
| robust_down | BP | GO:0048812 | neuron projection morphogenesis | 82/1829 | 452/10880 | 0.237269204462999 | 0.709604300985393 | 0.655485440071894 | UST/NEGR1/DCLK1/PTCH1/CYFIP1/PLXNB1/SSNA1/PTP | 82 | FALSE | FALSE |
| robust_down | BP | GO:0002683 | negative regulation of immune system process | 67/1829 | 366/10880 | 0.23748444757809 | 0.709687657018974 | 0.655562438853157 | GATA2/SERPING1/STAT6/AXL/LRRC32/PTPRS/MCOLN1/ | 67 | FALSE | FALSE |
| robust_down | BP | GO:0046777 | protein autophosphorylation | 21/1829 | 106/10880 | 0.23757252248355 | 0.709687657018974 | 0.655562438853157 | GRK5/RIPK1/PDGFRB/PDGFRA/ULK1/STK24/MARK2/ACV | 21 | FALSE | FALSE |
| robust_down | BP | GO:0006275 | regulation of DNA replication | 19/1829 | 95/10880 | 0.238065437847741 | 0.710748088777178 | 0.656541995454952 | BRPF3/EGFR/JADE3/JADE2/ACVRL1/JADE1/CDK2/CHRA | 19 | FALSE | FALSE |
| robust_down | BP | GO:0071453 | cellular response to oxygen levels | 26/1829 | 134/10880 | 0.240626367427555 | 0.717562309811453 | 0.662836521386089 | JUND/VASN/LPAR1/ATF4/ENO1/EPAS1/FOXO1/FOS/SIR | 26 | FALSE | FALSE |
| robust_down | BP | GO:1900180 | regulation of protein localization to nucleus | 26/1829 | 134/10880 | 0.240626367427555 | 0.717562309811453 | 0.662836521386089 | CREBBP/JUP/MCOLN1/EP300/NPM1/APOD/GLUL/PRKCD | 26 | FALSE | FALSE |
| robust_down | BP | GO:0006805 | xenobiotic metabolic process | 12/1829 | 57/10880 | 0.241349830842571 | 0.717643207346665 | 0.66291124916944 | AKR1C1/ADA/AOX1/ACSL1/TPMT/FMO2/GSTM4/ABCB1 | 12 | FALSE | FALSE |
| robust_down | BP | GO:0007589 | body fluid secretion | 12/1829 | 57/10880 | 0.241349830842571 | 0.717643207346665 | 0.66291124916944 | NEGR1/ADA/WNK3/PPP3CA/NCOA1/GPAT4/NCOR2/ABC | 12 | FALSE | FALSE |
| robust_down | BP | GO:0035914 | skeletal muscle cell differentiation | 12/1829 | 57/10880 | 0.241349830842571 | 0.717643207346665 | 0.66291124916944 | NUPR1/MAFF/HIVEP3/EGR1/FOS/SAP30/NR4A1/DDX5/ | 12 | FALSE | FALSE |
| robust_down | BP | GO:0042058 | regulation of epidermal growth factor receptor signalin | 12/1829 | 57/10880 | 0.241349830842571 | 0.717643207346665 | 0.66291124916944 | GPRC5A/SPRY2/EGFR/ZFYVE28/PTPN12/PSEN1/SOS1/E | 12 | FALSE | FALSE |
| robust_down | BP | GO:0044088 | regulation of vacuole organization | 12/1829 | 57/10880 | 0.241349830842571 | 0.717643207346665 | 0.66291124916944 | SNX30/NUPR1/MCOLN1/TBC1D12/SEC22B/PIP4K2C/U | 12 | FALSE | FALSE |
| robust_down | BP | GO:0016101 | diterpenoid metabolic process | 9/1829 | 41/10880 | 0.242629019741879 | 0.719785456954464 | 0.664890117427372 | ADH1B/AKR1C1/LDLR/RDH10/RETSAT/AKR1C3/ALDH1A | 9 | FALSE | FALSE |
| robust_down | BP | GO:0045668 | negative regulation of osteoblast differentiation | 9/1829 | 41/10880 | 0.242629019741879 | 0.719785456954464 | 0.664890117427372 | PTCH1/SKI/ID1/AREG/SMAD3/PPARG/PTPRB/ID3/TMEM | 9 | FALSE | FALSE |
| robust_down | BP | GO:0046503 | glycerolipid catabolic process | 9/1829 | 41/10880 | 0.242629019741879 | 0.719785456954464 | 0.664890117427372 | SMPD4/APOB/DAGLA/FUT1/LDLR/PRDX6/GPIHBP1/ABH | 9 | FALSE | FALSE |

| set | ONTOLOGY | ID | Description | GeneRatio | BgRatio | pvalue | p.adjust | qvalue | geneID | Count | contains_NPPA | contains_NPPB |
|---|---|---|---|---|---|---|---|---|---|---|---|---|
| robust_down | BP | GO:0051293 | establishment of spindle localization | 9/1829 | 41/10880 | 0.242629019741879 | 0.719785456954464 | 0.664890117427372 | GPSM2/SPRY2/ZW10/CDK5RAP2/MCPH1/GPSM1/NDEL1 | 9 | FALSE | FALSE |
| robust_down | BP | GO:0090277 | positive regulation of peptide hormone secretion | 14/1829 | 68/10880 | 0.244348798648183 | 0.724470287361385 | 0.66921765337477 | NLGN2/IRS2/DOC2B/RPH3AL/SYBU/RAC1/PCK2/RAB8B/ | 14 | FALSE | FALSE |
| robust_down | BP | GO:0001776 | leukocyte homeostasis | 16/1829 | 79/10880 | 0.245630336332154 | 0.726486502024259 | 0.671080098900732 | AXL/ADA/CSF1/ANXA1/BCL10/TSC22D3/PKN1/BBIP1/S | 16 | FALSE | FALSE |
| robust_down | BP | GO:0009799 | specification of symmetry | 18/1829 | 90/10880 | 0.245783431525728 | 0.726486502024259 | 0.671080098900732 | SOX18/SOX17/DVL1/ALG5/TBX3/TGFBR2/DAAM2/SMAD | 18 | FALSE | FALSE |
| robust_down | BP | GO:0009855 | determination of bilateral symmetry | 18/1829 | 90/10880 | 0.245783431525728 | 0.726486502024259 | 0.671080098900732 | SOX18/SOX17/DVL1/ALG5/TBX3/TGFBR2/DAAM2/SMAD | 18 | FALSE | FALSE |
| robust_down | BP | GO:0043473 | pigmentation | 18/1829 | 90/10880 | 0.245783431525728 | 0.726486502024259 | 0.671080098900732 | RACK1/MYO7A/MLPH/EDA/SZT2/ANKRD27/AP3S2/BBS7 | 18 | FALSE | FALSE |
| robust_down | BP | GO:2001243 | negative regulation of intrinsic apoptotic signaling path | 18/1829 | 90/10880 | 0.245783431525728 | 0.726486502024259 | 0.671080098900732 | ZNF385A/RACK1/KDM1A/ATF4/ENO1/SNAI1/TPT1/RRN3 | 18 | FALSE | FALSE |
| robust_down | BP | GO:0048729 | tissue morphogenesis | 79/1829 | 436/10880 | 0.245874725311529 | 0.726486502024259 | 0.671080098900732 | BRD2/KLF4/MMP2/SPRY2/EGFR/SOX18/PTCH1/ADAMTS | 79 | FALSE | FALSE |
| robust_down | BP | GO:0009612 | response to mechanical stimulus | 30/1829 | 157/10880 | 0.248029232935973 | 0.732432456916371 | 0.676572578094688 | GSN/LTBR/MMP2/RELA/JUND/PTCH1/JUP/TEK/TMEM87 | 30 | FALSE | FALSE |
| robust_down | BP | GO:0045005 | DNA-templated DNA replication maintenance of fidelity | 11/1829 | 52/10880 | 0.249227602314987 | 0.735128697612553 | 0.67906318661668 | WRN/RBBP8/POLE/MCM8/MCM9/RFWD3/SAMHD1/TP5 | 11 | FALSE | FALSE |
| robust_down | BP | GO:0046513 | ceramide biosynthetic process | 11/1829 | 52/10880 | 0.249227602314987 | 0.735128697612553 | 0.67906318661668 | SMPD4/ST6GALNAC3/CERS2/B4GALT3/PRKCD/CLN8/OR | 11 | FALSE | FALSE |
| robust_down | BP | GO:0030866 | cortical actin cytoskeleton organization | 8/1829 | 36/10880 | 0.249830298227484 | 0.73522303070601 | 0.679150325278597 | FMNL2/EHD2/EPB41L3/PLEC/EZR/IQGAP1/RHOQ/NCKA[illegible] | 8 | FALSE | FALSE |
| robust_down | BP | GO:0071868 | cellular response to monoamine stimulus | 8/1829 | 36/10880 | 0.249830298227484 | 0.73522303070601 | 0.679150325278597 | PALM/SLC1A1/GNA11/GSK3A/ARRB2/PRKD1/FLNA/MBD | 8 | FALSE | FALSE |
| robust_down | BP | GO:0072528 | pyrimidine-containing compound biosynthetic process | 8/1829 | 36/10880 | 0.249830298227484 | 0.73522303070601 | 0.679150325278597 | SLC4A7/SHMT1/CMPK1/UCK1/AK9/TPK1/SLC25A19/SLC | 8 | FALSE | FALSE |
| robust_down | BP | GO:1905898 | positive regulation of response to endoplasmic reticulum | 8/1829 | 36/10880 | 0.249830298227484 | 0.73522303070601 | 0.679150325278597 | BAG6/SIRT1/TMX1/NCK1/NCK2/XBP1/BCAP31/SGTA | 8 | FALSE | FALSE |
| robust_down | BP | GO:0060070 | canonical Wnt signaling pathway | 45/1829 | 242/10880 | 0.250160998037523 | 0.735776040460819 | 0.679661159051717 | TMEM88/TLE2/KLF4/EGFR/CTNNBIP1/JUP/EP300/SHIS | 45 | FALSE | FALSE |
| robust_down | BP | GO:0045216 | cell-cell junction organization | 28/1829 | 146/10880 | 0.250720061327527 | 0.736999701095693 | 0.680791495675431 | NLGN2/LIMS2/JUP/PKP4/PTPN23/SNAI1/CDH19/RAC1/ | 28 | FALSE | FALSE |
| robust_down | BP | GO:0043254 | regulation of protein-containing complex assembly | 63/1829 | 345/10880 | 0.252265432445922 | 0.738243178131316 | 0.681940137377268 | GSN/RACK1/EPS8/CDC42EP2/CYFIP1/CTNNBIP1/HES1/ | 63 | FALSE | FALSE |
| robust_down | BP | GO:0003151 | outflow tract morphogenesis | 13/1829 | 63/10880 | 0.252517864403222 | 0.738243178131316 | 0.681940137377268 | SOX18/HES1/TGFBR3/SOX17/DVL1/RARA/TBX3/TGFBR2 | 13 | FALSE | FALSE |
| robust_down | BP | GO:0010657 | muscle cell apoptotic process | 13/1829 | 63/10880 | 0.252517864403222 | 0.738243178131316 | 0.681940137377268 | NUPR1/NACA/BAG1/ATF4/FOXO1/SIRT1/ZC3H12A/ATP | 13 | FALSE | FALSE |
| robust_down | BP | GO:0034728 | nucleosome organization | 13/1829 | 63/10880 | 0.252517864403222 | 0.738243178131316 | 0.681940137377268 | BRD2/NPM1/CHRAC1/SHPRH/CHD2/DAXX/CHD1/UBN1 | 13 | FALSE | FALSE |
| robust_down | BP | GO:0061326 | renal tubule development | 13/1829 | 63/10880 | 0.252517864403222 | 0.738243178131316 | 0.681940137377268 | PTCH1/CTNNBIP1/HES1/PBX1/LAMA5/LGR4/BMP2/HS3 | 13 | FALSE | FALSE |
| robust_down | BP | GO:0099068 | postsynapse assembly | 13/1829 | 63/10880 | 0.252517864403222 | 0.738243178131316 | 0.681940137377268 | NLGN2/PTPRS/TRIM47/RAC1/S1PR2/SIGMAR1/ELMO1/S | 13 | FALSE | FALSE |
| robust_down | BP | GO:0030183 | B cell differentiation | 19/1829 | 96/10880 | 0.253137847674656 | 0.738243178131316 | 0.681940137377268 | ZFP36L2/MALT1/PHF14/EP300/VCAM1/ADA/KLF6/NFKB | 19 | FALSE | FALSE |
| robust_down | BP | GO:1901987 | regulation of cell cycle phase transition | 60/1829 | 328/10880 | 0.253757124892188 | 0.738243178131316 | 0.681940137377268 | CTDSP2/KLF4/ZFP36L2/EGFR/ZW10/RBBP8/RAD1/FOX | 60 | FALSE | FALSE |
| robust_down | BP | GO:0032963 | collagen metabolic process | 15/1829 | 74/10880 | 0.253837587652596 | 0.738243178131316 | 0.681940137377268 | TNS2/PEPD/MMP2/ID1/ADAM15/CST3/KLF15/RETREG2 | 15 | FALSE | FALSE |
| robust_down | BP | GO:0046545 | development of primary female sexual characteristics | 15/1829 | 74/10880 | 0.253837587652596 | 0.738243178131316 | 0.681940137377268 | MMP2/NUPR1/EIF2B5/PDGFRA/RAC1/SIRT1/MMP14/N[illegible] | 15 | FALSE | FALSE |
| robust_down | BP | GO:0007368 | determination of left/right symmetry | 17/1829 | 85/10880 | 0.253904442779883 | 0.738243178131316 | 0.681940137377268 | SOX18/SOX17/DVL1/ALG5/TBX3/TGFBR2/DAAM2/SMAD | 17 | FALSE | FALSE |
| robust_down | BP | GO:0009062 | fatty acid catabolic process | 17/1829 | 85/10880 | 0.253904442779883 | 0.738243178131316 | 0.681940137377268 | IRS1/IRS2/LPIN2/HSD17B4/SLC27A4/ACACB/ACADVL/ | 17 | FALSE | FALSE |
| robust_down | BP | GO:0046394 | carboxylic acid biosynthetic process | 40/1829 | 214/10880 | 0.253965203007675 | 0.738243178131316 | 0.681940137377268 | ACSM3/DPYD/HSD17B4/ACACB/BCAT1/ACSL1/ACSS1/P | 40 | FALSE | FALSE |
| robust_down | BP | GO:0019722 | calcium-mediated signaling | 29/1829 | 152/10880 | 0.255416389220345 | 0.738243178131316 | 0.681940137377268 | NEGR1/MCOLN1/PTBP1/ADA/PDGFRB/PDGFRA/PPP3CA | 29 | FALSE | FALSE |
| robust_down | BP | GO:1902850 | microtubule cytoskeleton organization involved in mitos | 24/1829 | 124/10880 | 0.255765079962044 | 0.738243178131316 | 0.681940137377268 | GPSM2/STAG1/SPRY2/ZW10/STAG2/CDK5RAP2/TACC1 | 24 | FALSE | FALSE |
| robust_down | BP | GO:1990138 | neuron projection extension | 24/1829 | 124/10880 | 0.255765079962044 | 0.738243178131316 | 0.681940137377268 | DCLK1/CYFIP1/SSNA1/PTPRS/CPNE8/SHTN1/DVL1/ULK | 24 | FALSE | FALSE |
| robust_down | BP | GO:0000731 | DNA synthesis involved in DNA repair | 7/1829 | 31/10880 | 0.257106334656321 | 0.738243178131316 | 0.681940137377268 | WRN/POLE/REV1/POLA1/USP1/SIRT1/MAD2L2 | 7 | FALSE | FALSE |
| robust_down | BP | GO:0007031 | peroxisome organization | 7/1829 | 31/10880 | 0.257106334656321 | 0.738243178131316 | 0.681940137377268 | TMEM135/MFF/LONP2/RAB8B/PEX11A/ACOX1/MAVS | 7 | FALSE | FALSE |
| robust_down | BP | GO:0036257 | multivesicular body organization | 7/1829 | 31/10880 | 0.257106334656321 | 0.738243178131316 | 0.681940137377268 | HGS/VPS37C/IST1/UBAP1/RAB11A/CHMP3/STAM2 | 7 | FALSE | FALSE |
| robust_down | BP | GO:0043403 | skeletal muscle tissue regeneration | 7/1829 | 31/10880 | 0.257106334656321 | 0.738243178131316 | 0.681940137377268 | NACA/PPP3CA/ANXA1/CD9/LARGE1/BIN3/SPAAR | 7 | FALSE | FALSE |
| robust_down | BP | GO:0045740 | positive regulation of DNA replication | 7/1829 | 31/10880 | 0.257106334656321 | 0.738243178131316 | 0.681940137377268 | BRPF3/EGFR/CDK2/DHX9/ENDOG/INO80/E2F8 | 7 | FALSE | FALSE |
| robust_down | BP | GO:0051985 | negative regulation of chromosome segregation | 7/1829 | 31/10880 | 0.257106334656321 | 0.738243178131316 | 0.681940137377268 | ZW10/CDK5RAP2/DUSP1/SIRT1/MAD2L2/IK/SPC24 | 7 | FALSE | FALSE |
| robust_down | BP | GO:0090504 | epiboly | 7/1829 | 31/10880 | 0.257106334656321 | 0.738243178131316 | 0.681940137377268 | ACVRL1/FLNA/MEGF8/RREB1/RHOA/ITGA5/ADAM17 | 7 | FALSE | FALSE |
| robust_down | BP | GO:0140448 | signaling receptor ligand precursor processing | 7/1829 | 31/10880 | 0.257106334656321 | 0.738243178131316 | 0.681940137377268 | DPP4/FURIN/ERO1B/ECE1/PCSK6/ATP6AP2/ADAM17 | 7 | FALSE | FALSE |
| robust_down | BP | GO:1901185 | negative regulation of ERBB signaling pathway | 7/1829 | 31/10880 | 0.257106334656321 | 0.738243178131316 | 0.681940137377268 | GPRC5A/EGFR/ZFYVE28/PTPN12/PSEN1/ERRFI1/CBLB | 7 | FALSE | FALSE |
| robust_down | BP | GO:1903307 | positive regulation of regulated secretory pathway | 7/1829 | 31/10880 | 0.257106334656321 | 0.738243178131316 | 0.681940137377268 | GATA2/DOC2B/RPH3AL/PPP3CA/SYT7/VAMP8/KCNB1 | 7 | FALSE | FALSE |
| robust_down | BP | GO:0046605 | regulation of centrosome cycle | 10/1829 | 47/10880 | 0.257514304459158 | 0.738243178131316 | 0.681940137377268 | CDK5RAP2/NPM1/SIRT1/MCPH1/POC1B/CDK11B/CHMP | 10 | FALSE | FALSE |
| robust_down | BP | GO:0072678 | T cell migration | 10/1829 | 47/10880 | 0.257514304459158 | 0.738243178131316 | 0.681940137377268 | ICAM1/APOD/ABL2/PLEC/IL27RA/SPNS2/CCL2/SELENO | 10 | FALSE | FALSE |
| robust_down | BP | GO:0030098 | lymphocyte differentiation | 51/1829 | 277/10880 | 0.257727048769598 | 0.738243178131316 | 0.681940137377268 | BRD2/ZFP36L2/STAT6/AXL/MALT1/PHF14/EP300/VCAM | 51 | FALSE | FALSE |
| robust_down | BP | GO:1903322 | positive regulation of protein modification by small pro | 22/1829 | 113/10880 | 0.258015013290491 | 0.738243178131316 | 0.681940137377268 | KDM1A/RPS2/MALT1/BIRC2/BIRC3/NPM1/BCL10/ZC3H | 22 | FALSE | FALSE |
| robust_down | BP | GO:0010508 | positive regulation of autophagy | 30/1829 | 158/10880 | 0.259902837994302 | 0.738243178131316 | 0.681940137377268 | DCN/SNX30/TOM1/SH3BP4/DEPTOR/FOXO1/PIP4K2C/U | 30 | FALSE | FALSE |
| robust_down | BP | GO:0055001 | muscle cell development | 30/1829 | 158/10880 | 0.259902837994302 | 0.738243178131316 | 0.681940137377268 | KDM1A/SKI/HES1/MAML1/NACA/PDGFRB/PDGFRA/PPP | 30 | FALSE | FALSE |
| robust_down | BP | GO:0071805 | potassium ion transmembrane transport | 20/1829 | 102/10880 | 0.25997686847387 | 0.738243178131316 | 0.681940137377268 | SLC9A7/MCOLN1/KCNIP2/KCNJ11/KCNJ12/GNB2/PKD2/ | 20 | FALSE | FALSE |
| robust_down | BP | GO:0042102 | positive regulation of T cell proliferation | 12/1829 | 58/10880 | 0.261155850550535 | 0.738243178131316 | 0.681940137377268 | HES1/VCAM1/PPP3CA/ANXA1/CD55/TGFBR2/NCK1/NCK | 12 | FALSE | FALSE |
| robust_down | BP | GO:0045666 | positive regulation of neuron differentiation | 12/1829 | 58/10880 | 0.261155850550535 | 0.738243178131316 | 0.681940137377268 | GATA2/BMP2/RARA/NCOA1/NGF/ADRA2B/TGIF1/BCL6 | 12 | FALSE | FALSE |
| robust_down | BP | GO:0061512 | protein localization to cilium | 12/1829 | 58/10880 | 0.261155850550535 | 0.738243178131316 | 0.681940137377268 | WDR19/LPAR1/IFT122/BBIP1/TUB/RAB8A/RAB11A/GDI | 12 | FALSE | FALSE |
| robust_down | BP | GO:0030308 | negative regulation of cell growth | 25/1829 | 130/10880 | 0.261160069799795 | 0.738243178131316 | 0.681940137377268 | RACK1/PTPRS/SH3BP4/ADAM15/ING1/SOX17/ENO1/RG | 25 | FALSE | FALSE |
| robust_down | BP | GO:0071897 | DNA biosynthetic process | 25/1829 | 130/10880 | 0.261160069799795 | 0.738243178131316 | 0.681940137377268 | WRN/JADE3/POLE/JADE2/PDGFRB/TNKS1BP1/REV1/POL | 25 | FALSE | FALSE |
| robust_down | BP | GO:0051098 | regulation of binding | 16/1829 | 80/10880 | 0.262469434880514 | 0.738243178131316 | 0.681940137377268 | RACK1/SKI/RIPOR1/HES1/ADAM15/RARA/BCL3/ZNF593 | 16 | FALSE | FALSE |
| robust_down | BP | GO:0042254 | ribosome biogenesis | 53/1829 | 289/10880 | 0.262834340717076 | 0.738243178131316 | 0.681940137377268 | RPS5/GTF3A/DHX37/NPM1/TBL3/RPL5/RPLP0/RPLP0P6 | 53 | FALSE | FALSE |
| robust_down | BP | GO:0051235 | maintenance of location | 31/1829 | 164/10880 | 0.264194970749198 | 0.738243178131316 | 0.681940137377268 | ARHGAP21/GPSM2/MORC3/MCOLN1/SYNE1/DBN1/AKA | 31 | FALSE | FALSE |
| robust_down | BP | GO:0006929 | substrate-dependent cell migration | 6/1829 | 26/10880 | 0.264277548610055 | 0.738243178131316 | 0.681940137377268 | SHTN1/STON1/SDCBP/NCK1/CD2AP/NTN1 | 6 | FALSE | FALSE |
| robust_down | BP | GO:0036314 | response to sterol | 6/1829 | 26/10880 | 0.264277548610055 | 0.738243178131316 | 0.681940137377268 | PTCH1/TGFBR2/ABCA1/TGFBR1/RORA/NFE2L1 | 6 | FALSE | FALSE |
| robust_down | BP | GO:0043330 | response to exogenous dsRNA | 6/1829 | 26/10880 | 0.264277548610055 | 0.738243178131316 | 0.681940137377268 | RFTN1/DHX9/KCNJ8/NFKBIA/TICAM1/MAVS | 6 | FALSE | FALSE |
| robust_down | BP | GO:0045923 | positive regulation of fatty acid metabolic process | 6/1829 | 26/10880 | 0.264277548610055 | 0.738243178131316 | 0.681940137377268 | IRS1/IRS2/CPT1A/PPARG/GPIHBP1/MLYCD | 6 | FALSE | FALSE |

| set | ONTOLOGY | ID | Description | GeneRatio | BgRatio | pvalue | p.adjust | qvalue | geneID | Count | contains_NPPA | contains_NPPB |
|---|---|---|---|---|---|---|---|---|---|---|---|---|
| robust_down | BP | GO:0046326 | positive regulation of D-glucose import | 6/1829 | 26/10880 | 0.264277548610055 | 0.738243178131316 | 0.681940137377268 | IRS1/IRS2/KLF15/OSBPL8/RHOQ/MEF2A | 6 | FALSE | FALSE |
| robust_down | BP | GO:0070229 | negative regulation of lymphocyte apoptotic process | 6/1829 | 26/10880 | 0.264277548610055 | 0.738243178131316 | 0.681940137377268 | IRS2/ADA/BCL3/BCL10/TSC22D3/BCL6 | 6 | FALSE | FALSE |
| robust_down | BP | GO:0071353 | cellular response to interleukin-4 | 6/1829 | 26/10880 | 0.264277548610055 | 0.738243178131316 | 0.681940137377268 | STAT6/KEAP1/RPL3/FASN/MRC1/XBP1 | 6 | FALSE | FALSE |
| robust_down | BP | GO:0086011 | membrane repolarization during action potential | 6/1829 | 26/10880 | 0.264277548610055 | 0.738243178131316 | 0.681940137377268 | KCNIP2/YWHAE/KCNJ8/ATP1A1/FLNA/KCND3 | 6 | FALSE | FALSE |
| robust_down | BP | GO:1900016 | negative regulation of cytokine production involved in | 6/1829 | 26/10880 | 0.264277548610055 | 0.738243178131316 | 0.681940137377268 | RELA/APOD/ZC3H12A/ZFP36/TLR4/NFKBIA | 6 | FALSE | FALSE |
| robust_down | BP | GO:1990573 | potassium ion import across plasma membrane | 6/1829 | 26/10880 | 0.264277548610055 | 0.738243178131316 | 0.681940137377268 | KCNJ11/KCNJ12/HCN2/SLC12A7/KCNJ8/ATP1A1 | 6 | FALSE | FALSE |
| robust_down | BP | GO:2001234 | negative regulation of apoptotic signaling pathway | 34/1829 | 181/10880 | 0.264648095886891 | 0.738243178131316 | 0.681940137377268 | KLF4/RELA/ZNF385A/RACK1/KDM1A/ICAM1/ATF4/RIPK1 | 34 | FALSE | FALSE |
| robust_down | BP | GO:0043491 | phosphatidylinositol 3-kinase/protein kinase B signal tr | 47/1829 | 255/10880 | 0.265458014652672 | 0.738243178131316 | 0.681940137377268 | DCN/IRS1/KLF4/RACK1/SPRY2/EGFR/AXL/KBTBD2/PTPN | 47 | FALSE | FALSE |
| robust_down | BP | GO:0030001 | metal ion transport | 87/1829 | 485/10880 | 0.266025979266627 | 0.738243178131316 | 0.681940137377268 | SCARA5/SLC9A7/CALHM2/HES1/MCOLN1/SLC5A6/ATF4/ | 87 | FALSE | FALSE |
| robust_down | BP | GO:0009225 | nucleotide-sugar metabolic process | 9/1829 | 42/10880 | 0.266244911905306 | 0.738243178131316 | 0.681940137377268 | MGAT1/UAP1/GFPT2/GNPDA2/GSK3A/SLC35C1/CMAHP | 9 | FALSE | FALSE |
| robust_down | BP | GO:0035051 | cardiocyte differentiation | 26/1829 | 136/10880 | 0.266270774821601 | 0.738243178131316 | 0.681940137377268 | EGFR/SOX18/HES1/MAML1/VCAM1/PDGFRB/TGFBR3/S[illegible] | 26 | FALSE | FALSE |
| robust_down | BP | GO:0071478 | cellular response to radiation | 26/1829 | 136/10880 | 0.266270774821601 | 0.738243178131316 | 0.681940137377268 | NMT2/MMP2/KDM1A/WRN/CREBBP/EP300/RAD1/ATF4 | 26 | FALSE | FALSE |
| robust_down | BP | GO:0071674 | mononuclear cell migration | 26/1829 | 136/10880 | 0.266270774821601 | 0.738243178131316 | 0.681940137377268 | MMP2/EPS8/ICAM1/CSF1/APOD/ANXA1/DUSP1/ABL2/[illegible] | 26 | FALSE | FALSE |
| robust_down | BP | GO:0018205 | peptidyl-lysine modification | 21/1829 | 108/10880 | 0.26635907068635 | 0.738243178131316 | 0.681940137377268 | RELA/CREBBP/EP300/EHMT1/KLF15/ZMIZ1/TOPORS/B | 21 | FALSE | FALSE |
| robust_down | BP | GO:0034329 | cell junction assembly | 66/1829 | 364/10880 | 0.266499581314969 | 0.738243178131316 | 0.681940137377268 | CLSTN2/NEGR1/MUSK/NLGN2/PTPN13/PLXNB1/CORO2[illegible] | 66 | FALSE | FALSE |
| robust_down | BP | GO:0006631 | fatty acid metabolic process | 51/1829 | 278/10880 | 0.266804832356128 | 0.738243178131316 | 0.681940137377268 | SREBF1/IRS1/ACSM3/MCRIP2/IRS2/C3/AKR1C1/LPIN2 | 51 | FALSE | FALSE |
| robust_down | BP | GO:0034341 | response to type II interferon | 19/1829 | 97/10880 | 0.268574940323222 | 0.738243178131316 | 0.681940137377268 | GSN/GPR146/CDC42EP2/STX8/LCN10/RAF1/IFITM2/MR[illegible] | 19 | FALSE | FALSE |
| robust_down | BP | GO:0006081 | aldehyde metabolic process | 11/1829 | 53/10880 | 0.270319454829741 | 0.738243178131316 | 0.681940137377268 | AKR1C1/CACNA1H/BMP2/TALDO1/KDM3A/PDXK/RDH1[illegible] | 11 | FALSE | FALSE |
| robust_down | BP | GO:0061180 | mammary gland epithelium development | 11/1829 | 53/10880 | 0.270319454829741 | 0.738243178131316 | 0.681940137377268 | STAT6/PTCH1/CSF1/AREG/TBX3/EPHA2/MSX1/CEBPB/ | 11 | FALSE | FALSE |
| robust_down | BP | GO:0032231 | regulation of actin filament bundle assembly | 17/1829 | 86/10880 | 0.270367969039596 | 0.738243178131316 | 0.681940137377268 | WASF2/CORO2B/LPAR1/ARHGAP6/SORBS3/RAC1/SMAD | 17 | FALSE | FALSE |
| robust_down | BP | GO:0035725 | sodium ion transmembrane transport | 17/1829 | 86/10880 | 0.270367969039596 | 0.738243178131316 | 0.681940137377268 | SLC9A7/MCOLN1/SLC5A6/WNK3/SCN3A/SLC4A7/SLC41A | 17 | FALSE | FALSE |
| robust_down | BP | GO:0000729 | DNA double-strand break processing | 5/1829 | 21/10880 | 0.270961096565282 | 0.738243178131316 | 0.681940137377268 | RBBP8/RNF138/EXD2/RAD50/HELQ | 5 | FALSE | FALSE |
| robust_down | BP | GO:0003177 | pulmonary valve development | 5/1829 | 21/10880 | 0.270961096565282 | 0.738243178131316 | 0.681940137377268 | ADAMTS5/TNFRSF1B/TNFRSF1A/HEYL/RBPJ | 5 | FALSE | FALSE |
| robust_down | BP | GO:0018345 | protein palmitoylation | 5/1829 | 21/10880 | 0.270961096565282 | 0.738243178131316 | 0.681940137377268 | GLUL/ZDHHC20/ZDHHC2/SELENOK/ZDHHC9 | 5 | FALSE | FALSE |
| robust_down | BP | GO:0021884 | forebrain neuron development | 5/1829 | 21/10880 | 0.270961096565282 | 0.738243178131316 | 0.681940137377268 | LHX6/ZMIZ1/RAC1/SECISBP2/OGDH | 5 | FALSE | FALSE |
| robust_down | BP | GO:0032042 | mitochondrial DNA metabolic process | 5/1829 | 21/10880 | 0.270961096565282 | 0.738243178131316 | 0.681940137377268 | ENDOG/NEURL4/TWNK/METTL4/POLG | 5 | FALSE | FALSE |
| robust_down | BP | GO:0032400 | melanosome localization | 5/1829 | 21/10880 | 0.270961096565282 | 0.738243178131316 | 0.681940137377268 | MLPH/BBS7/RAB11A/DCTN2/MYO5A | 5 | FALSE | FALSE |
| robust_down | BP | GO:0033032 | regulation of myeloid cell apoptotic process | 5/1829 | 21/10880 | 0.270961096565282 | 0.738243178131316 | 0.681940137377268 | ANXA1/THRA/SIRT1/PIK3CB/ADAM17 | 5 | FALSE | FALSE |
| robust_down | BP | GO:0033688 | regulation of osteoblast proliferation | 5/1829 | 21/10880 | 0.270961096565282 | 0.738243178131316 | 0.681940137377268 | FBLN5/PLXNB1/BMP2/SMAD3/RHOA | 5 | FALSE | FALSE |
| robust_down | BP | GO:0034391 | regulation of smooth muscle cell apoptotic process | 5/1829 | 21/10880 | 0.270961096565282 | 0.738243178131316 | 0.681940137377268 | BAG1/ATF4/FOXO1/SIRT1/PPARG | 5 | FALSE | FALSE |
| robust_down | BP | GO:0034505 | tooth mineralization | 5/1829 | 21/10880 | 0.270961096565282 | 0.738243178131316 | 0.681940137377268 | SLC4A2/NECTIN1/FAM20C/FAM20A/ALPL | 5 | FALSE | FALSE |
| robust_down | BP | GO:0036296 | response to increased oxygen levels | 5/1829 | 21/10880 | 0.270961096565282 | 0.738243178131316 | 0.681940137377268 | MMP2/FOXO1/CAT/BNIP3/ATP6V0A2 | 5 | FALSE | FALSE |
| robust_down | BP | GO:0045577 | regulation of B cell differentiation | 5/1829 | 21/10880 | 0.270961096565282 | 0.738243178131316 | 0.681940137377268 | ZFP36L2/MMP14/XBP1/BCL6/NCKAP1L | 5 | FALSE | FALSE |
| robust_down | BP | GO:0046037 | GMP metabolic process | 5/1829 | 21/10880 | 0.270961096565282 | 0.738243178131316 | 0.681940137377268 | ADA/ATIC/CASK/GMPS/IMPDH1 | 5 | FALSE | FALSE |
| robust_down | BP | GO:0046461 | neutral lipid catabolic process | 5/1829 | 21/10880 | 0.270961096565282 | 0.738243178131316 | 0.681940137377268 | APOB/DAGLA/FUT1/GPIHBP1/ABHD12 | 5 | FALSE | FALSE |
| robust_down | BP | GO:0046464 | acylglycerol catabolic process | 5/1829 | 21/10880 | 0.270961096565282 | 0.738243178131316 | 0.681940137377268 | APOB/DAGLA/FUT1/GPIHBP1/ABHD12 | 5 | FALSE | FALSE |
| robust_down | BP | GO:0046475 | glycerophospholipid catabolic process | 5/1829 | 21/10880 | 0.270961096565282 | 0.738243178131316 | 0.681940137377268 | SMPD4/LDLR/PRDX6/ABHD12/PLA2G5 | 5 | FALSE | FALSE |
| robust_down | BP | GO:0070723 | response to cholesterol | 5/1829 | 21/10880 | 0.270961096565282 | 0.738243178131316 | 0.681940137377268 | PTCH1/TGFBR2/ABCA1/TGFBR1/NFE2L1 | 5 | FALSE | FALSE |
| robust_down | BP | GO:0071218 | cellular response to misfolded protein | 5/1829 | 21/10880 | 0.270961096565282 | 0.738243178131316 | 0.681940137377268 | RXRA/UFD1/RARA/NCOA3/DNAJB12 | 5 | FALSE | FALSE |
| robust_down | BP | GO:1900745 | positive regulation of p38MAPK cascade | 5/1829 | 21/10880 | 0.270961096565282 | 0.738243178131316 | 0.681940137377268 | SASH1/BMP2/ZC3H12A/MAP3K5/MAP3K4 | 5 | FALSE | FALSE |
| robust_down | BP | GO:1902993 | positive regulation of amyloid precursor protein cataboli | 5/1829 | 21/10880 | 0.270961096565282 | 0.738243178131316 | 0.681940137377268 | RELA/SP1/GSK3A/SPON1/ABCG1 | 5 | FALSE | FALSE |
| robust_down | BP | GO:1904994 | regulation of leukocyte adhesion to vascular endothelial | 5/1829 | 21/10880 | 0.270961096565282 | 0.738243178131316 | 0.681940137377268 | KLF4/RELA/IRAK1/NFAT5/RHOA | 5 | FALSE | FALSE |
| robust_down | BP | GO:1901989 | positive regulation of cell cycle phase transition | 15/1829 | 75/10880 | 0.271526751975575 | 0.738243178131316 | 0.681940137377268 | EGFR/PBX1/NPM1/ANXA1/ANAPC5/TMOD3/NSMCE2/ST | 15 | FALSE | FALSE |
| robust_down | BP | GO:1903557 | positive regulation of tumor necrosis factor superfamily | 15/1829 | 75/10880 | 0.271526751975575 | 0.738243178131316 | 0.681940137377268 | AKAP12/RIPK1/NFATC4/BCL10/PSEN1/DHX9/NRDC/CD1 | 15 | FALSE | FALSE |
| robust_down | BP | GO:0046209 | nitric oxide metabolic process | 13/1829 | 64/10880 | 0.271708173538794 | 0.738243178131316 | 0.681940137377268 | KLF4/SLC7A6/RAC1/GLA/ZC3H12A/SMAD3/PKD2/NFATC | 13 | FALSE | FALSE |
| robust_down | BP | GO:1901992 | positive regulation of mitotic cell cycle phase transition | 13/1829 | 64/10880 | 0.271708173538794 | 0.738243178131316 | 0.681940137377268 | EGFR/PBX1/ANXA1/ANAPC5/TMOD3/NSMCE2/RAB11A/ | 13 | FALSE | FALSE |
| robust_down | BP | GO:0009267 | cellular response to starvation | 30/1829 | 159/10880 | 0.272005615962808 | 0.738243178131316 | 0.681940137377268 | CADPS2/SREBF1/KLF10/SP1/RIPOR1/WRN/ATF4/SZT2/ | 30 | FALSE | FALSE |
| robust_down | BP | GO:0010721 | negative regulation of cell development | 33/1829 | 176/10880 | 0.272250962935632 | 0.738243178131316 | 0.681940137377268 | GATA2/NEGR1/SKI/HES1/PTPRS/CERS2/RGMA/PPP3CA/ | 33 | FALSE | FALSE |
| robust_down | BP | GO:0006633 | fatty acid biosynthetic process | 22/1829 | 114/10880 | 0.272334188703898 | 0.738243178131316 | 0.681940137377268 | ACSM3/HSD17B4/ACACB/ACSL1/ACSS1/PRKAB1/ACADV | 22 | FALSE | FALSE |
| robust_down | BP | GO:0007033 | vacuole organization | 43/1829 | 233/10880 | 0.273574245883962 | 0.738243178131316 | 0.681940137377268 | SNX30/NUPR1/TOM1/MYO7A/ATP6V0A1/MCOLN1/EP3[illegible] | 43 | FALSE | FALSE |
| robust_down | BP | GO:0044703 | multi-organism reproductive process | 25/1829 | 131/10880 | 0.27456066500648 | 0.738243178131316 | 0.681940137377268 | MMP2/THBD/EMP2/RARA/SERPINA5/MAFF/ITGB4/FOS/ | 25 | FALSE | FALSE |
| robust_down | BP | GO:0016053 | organic acid biosynthetic process | 40/1829 | 216/10880 | 0.274660869474721 | 0.738243178131316 | 0.681940137377268 | ACSM3/DPYD/HSD17B4/ACACB/BCAT1/ACSL1/ACSS1/P | 40 | FALSE | FALSE |
| robust_down | BP | GO:0030900 | forebrain development | 47/1829 | 256/10880 | 0.275054393712618 | 0.738243178131316 | 0.681940137377268 | GATA2/EGFR/KDM1A/AXL/SKI/LHX6/HES1/PTPRS/LPAR | 47 | FALSE | FALSE |
| robust_down | BP | GO:0010965 | regulation of mitotic sister chromatid separation | 8/1829 | 37/10880 | 0.275455173655988 | 0.738243178131316 | 0.681940137377268 | ZW10/CDK5RAP2/DUSP1/ANAPC5/MAD2L2/NSMCE2/IK | 8 | FALSE | FALSE |
| robust_down | BP | GO:0032881 | regulation of polysaccharide metabolic process | 8/1829 | 37/10880 | 0.275455173655988 | 0.738243178131316 | 0.681940137377268 | IRS1/IRS2/GSK3A/PPP1R3F/PDGFB/INPP5K/HAS2/AP2A1 | 8 | FALSE | FALSE |
| robust_down | BP | GO:0051099 | positive regulation of binding | 8/1829 | 37/10880 | 0.275455173655988 | 0.738243178131316 | 0.681940137377268 | SKI/RIPOR1/HES1/RARA/AKTIP/GPSM1/PLAUR/MET | 8 | FALSE | FALSE |
| robust_down | BP | GO:0051445 | regulation of meiotic cell cycle | 8/1829 | 37/10880 | 0.275455173655988 | 0.738243178131316 | 0.681940137377268 | RAD1/STK35/DUSP1/ANAPC5/YTHDC2/MSX1/NPR2/ANA | 8 | FALSE | FALSE |
| robust_down | BP | GO:0070169 | positive regulation of biomineral tissue development | 8/1829 | 37/10880 | 0.275455173655988 | 0.738243178131316 | 0.681940137377268 | RXRA/ATF4/BMP2/SMAD3/OSR1/SLC4A2/FAM20C/CEBP | 8 | FALSE | FALSE |
| robust_down | BP | GO:0002070 | epithelial cell maturation | 4/1829 | 16/10880 | 0.276268604064785 | 0.738243178131316 | 0.681940137377268 | GATA2/EPAS1/GPAT4/XBP1 | 4 | FALSE | FALSE |
| robust_down | BP | GO:0002507 | tolerance induction | 4/1829 | 16/10880 | 0.276268604064785 | 0.738243178131316 | 0.681940137377268 | TGFBR2/CBLB/ITCH/NR5A2 | 4 | FALSE | FALSE |
| robust_down | BP | GO:0002902 | regulation of B cell apoptotic process | 4/1829 | 16/10880 | 0.276268604064785 | 0.738243178131316 | 0.681940137377268 | IRS2/ADA/BCL10/BCL6 | 4 | FALSE | FALSE |
| robust_down | BP | GO:0003091 | renal water homeostasis | 4/1829 | 16/10880 | 0.276268604064785 | 0.738243178131316 | 0.681940137377268 | HYAL2/AQP3/INPP5K/HAS2 | 4 | FALSE | FALSE |

| set | ONTOLOGY | ID | Description | GeneRatio | BgRatio | pvalue | p.adjust | qvalue | geneID | Count | contains_NPPA | contains_NPPB |
|---|---|---|---|---|---|---|---|---|---|---|---|---|
| robust_down | BP | GO:0006044 | N-acetylglucosamine metabolic process | 4/1829 | 16/10880 | 0.276268604064785 | 0.738243178131316 | 0.681940137377268 | CHST7/GNPDA2/LARGE1/CHST3 | 4 | FALSE | FALSE |
| robust_down | BP | GO:0006536 | glutamate metabolic process | 4/1829 | 16/10880 | 0.276268604064785 | 0.738243178131316 | 0.681940137377268 | GLUL/GLUD1/GOT1/FPGS | 4 | FALSE | FALSE |
| robust_down | BP | GO:0009168 | purine ribonucleoside monophosphate biosynthetic proc | 4/1829 | 16/10880 | 0.276268604064785 | 0.738243178131316 | 0.681940137377268 | ADA/ATIC/GMPS/IMPDH1 | 4 | FALSE | FALSE |
| robust_down | BP | GO:0010421 | hydrogen peroxide-mediated programmed cell death | 4/1829 | 16/10880 | 0.276268604064785 | 0.738243178131316 | 0.681940137377268 | RACK1/FOXO3/ENDOG/MET | 4 | FALSE | FALSE |
| robust_down | BP | GO:0010755 | regulation of plasminogen activation | 4/1829 | 16/10880 | 0.276268604064785 | 0.738243178131316 | 0.681940137377268 | ENO1/ANXA2/ANXA2P2/PLAUR | 4 | FALSE | FALSE |
| robust_down | BP | GO:0015693 | magnesium ion transport | 4/1829 | 16/10880 | 0.276268604064785 | 0.738243178131316 | 0.681940137377268 | SLC41A3/TRPM7/CNNM2/NIPA2 | 4 | FALSE | FALSE |
| robust_down | BP | GO:0016082 | synaptic vesicle priming | 4/1829 | 16/10880 | 0.276268604064785 | 0.738243178131316 | 0.681940137377268 | CADPS2/UNC13B/NAPA/STXBP5 | 4 | FALSE | FALSE |
| robust_down | BP | GO:0019377 | glycolipid catabolic process | 4/1829 | 16/10880 | 0.276268604064785 | 0.738243178131316 | 0.681940137377268 | GLA/PRKCD/NAGA/NEU1 | 4 | FALSE | FALSE |
| robust_down | BP | GO:0034349 | glial cell apoptotic process | 4/1829 | 16/10880 | 0.276268604064785 | 0.738243178131316 | 0.681940137377268 | AKAP12/PRKCD/TNFRSF21/CCL2 | 4 | FALSE | FALSE |
| robust_down | BP | GO:0034755 | iron ion transmembrane transport | 4/1829 | 16/10880 | 0.276268604064785 | 0.738243178131316 | 0.681940137377268 | SCARA5/MCOLN1/ABCB7/SLC11A2 | 4 | FALSE | FALSE |
| robust_down | BP | GO:0035855 | megakaryocyte development | 4/1829 | 16/10880 | 0.276268604064785 | 0.738243178131316 | 0.681940137377268 | WASF2/ZNF385A/EP300/FLNA | 4 | FALSE | FALSE |
| robust_down | BP | GO:0043249 | erythrocyte maturation | 4/1829 | 16/10880 | 0.276268604064785 | 0.738243178131316 | 0.681940137377268 | PTBP3/RAC1/G6PD/FAM210B | 4 | FALSE | FALSE |
| robust_down | BP | GO:0043371 | negative regulation of CD4-positive, alpha-beta T cell dif | 4/1829 | 16/10880 | 0.276268604064785 | 0.738243178131316 | 0.681940137377268 | ANXA1/ZC3H12A/BCL6/ZBTB7B | 4 | FALSE | FALSE |
| robust_down | BP | GO:0043407 | negative regulation of MAP kinase activity | 4/1829 | 16/10880 | 0.276268604064785 | 0.738243178131316 | 0.681940137377268 | DUSP1/AIDA/HIPK3/DNAJA1 | 4 | FALSE | FALSE |
| robust_down | BP | GO:0045063 | T-helper 1 cell differentiation | 4/1829 | 16/10880 | 0.276268604064785 | 0.738243178131316 | 0.681940137377268 | STAT6/NFKBIZ/ANXA1/IL18R1 | 4 | FALSE | FALSE |
| robust_down | BP | GO:0046653 | tetrahydrofolate metabolic process | 4/1829 | 16/10880 | 0.276268604064785 | 0.738243178131316 | 0.681940137377268 | ATIC/SHMT1/MTHFR/MTHFD1 | 4 | FALSE | FALSE |
| robust_down | BP | GO:0055093 | response to hyperoxia | 4/1829 | 16/10880 | 0.276268604064785 | 0.738243178131316 | 0.681940137377268 | MMP2/FOXO1/CAT/BNIP3 | 4 | FALSE | FALSE |
| robust_down | BP | GO:0060065 | uterus development | 4/1829 | 16/10880 | 0.276268604064785 | 0.738243178131316 | 0.681940137377268 | ERRFI1/ASH1L/SMAD4/KDM5B | 4 | FALSE | FALSE |
| robust_down | BP | GO:0060253 | negative regulation of glial cell proliferation | 4/1829 | 16/10880 | 0.276268604064785 | 0.738243178131316 | 0.681940137377268 | NEGR1/SKI/HES1/CERS2 | 4 | FALSE | FALSE |
| robust_down | BP | GO:0072350 | tricarboxylic acid metabolic process | 4/1829 | 16/10880 | 0.276268604064785 | 0.738243178131316 | 0.681940137377268 | EP300/ACACB/SIRT1/GLUD1 | 4 | FALSE | FALSE |
| robust_down | BP | GO:0090051 | negative regulation of cell migration involved in sprouti | 4/1829 | 16/10880 | 0.276268604064785 | 0.738243178131316 | 0.681940137377268 | KLF4/MMRN2/MMRN1/RHOA | 4 | FALSE | FALSE |
| robust_down | BP | GO:0097468 | programmed cell death in response to reactive oxygen s | 4/1829 | 16/10880 | 0.276268604064785 | 0.738243178131316 | 0.681940137377268 | RACK1/FOXO3/ENDOG/MET | 4 | FALSE | FALSE |
| robust_down | BP | GO:0098885 | modification of postsynaptic actin cytoskeleton | 4/1829 | 16/10880 | 0.276268604064785 | 0.738243178131316 | 0.681940137377268 | CYFIP1/BAIAP2/CAP1/RHOA | 4 | FALSE | FALSE |
| robust_down | BP | GO:0140354 | lipid import into cell | 4/1829 | 16/10880 | 0.276268604064785 | 0.738243178131316 | 0.681940137377268 | IRS2/SLC27A4/ACSL1/CD36 | 4 | FALSE | FALSE |
| robust_down | BP | GO:1902004 | positive regulation of amyloid-beta formation | 4/1829 | 16/10880 | 0.276268604064785 | 0.738243178131316 | 0.681940137377268 | RELA/SP1/GSK3A/ABCG1 | 4 | FALSE | FALSE |
| robust_down | BP | GO:1902074 | response to salt | 4/1829 | 16/10880 | 0.276268604064785 | 0.738243178131316 | 0.681940137377268 | ZC3H12A/NPR2/DAXX/ALPL | 4 | FALSE | FALSE |
| robust_down | BP | GO:1902644 | tertiary alcohol metabolic process | 4/1829 | 16/10880 | 0.276268604064785 | 0.738243178131316 | 0.681940137377268 | AKR1C1/CACNA1H/BMP2/AKR1C3 | 4 | FALSE | FALSE |
| robust_down | BP | GO:1903909 | regulation of receptor clustering | 4/1829 | 16/10880 | 0.276268604064785 | 0.738243178131316 | 0.681940137377268 | GSN/RAC1/SHISA6/ZDHHC2 | 4 | FALSE | FALSE |
| robust_down | BP | GO:1905564 | positive regulation of vascular endothelial cell proliferat | 4/1829 | 16/10880 | 0.276268604064785 | 0.738243178131316 | 0.681940137377268 | SP1/AKT3/PDPK1/ADAM17 | 4 | FALSE | FALSE |
| robust_down | BP | GO:2000811 | negative regulation of anoikis | 4/1829 | 16/10880 | 0.276268604064785 | 0.738243178131316 | 0.681940137377268 | TLE1/PTRH2/PTK2/ITGA5 | 4 | FALSE | FALSE |
| robust_down | BP | GO:0050768 | negative regulation of neurogenesis | 18/1829 | 92/10880 | 0.27763336534893 | 0.738243178131316 | 0.681940137377268 | GATA2/NEGR1/SKI/HES1/PTPRS/CERS2/RGMA/PPP3CA | 18 | FALSE | FALSE |
| robust_down | BP | GO:0002371 | dendritic cell cytokine production | 3/1829 | 11/10880 | 0.277790320666917 | 0.738243178131316 | 0.681940137377268 | TLR4/TICAM1/MAVS | 3 | FALSE | FALSE |
| robust_down | BP | GO:0002730 | regulation of dendritic cell cytokine production | 3/1829 | 11/10880 | 0.277790320666917 | 0.738243178131316 | 0.681940137377268 | TLR4/TICAM1/MAVS | 3 | FALSE | FALSE |
| robust_down | BP | GO:0003228 | atrial cardiac muscle tissue development | 3/1829 | 11/10880 | 0.277790320666917 | 0.738243178131316 | 0.681940137377268 | TBX3/MYH6/ENG | 3 | FALSE | FALSE |
| robust_down | BP | GO:0009084 | glutamine family amino acid biosynthetic process | 3/1829 | 11/10880 | 0.277790320666917 | 0.738243178131316 | 0.681940137377268 | GLUL/GLUD1/GOT1 | 3 | FALSE | FALSE |
| robust_down | BP | GO:0016446 | somatic hypermutation of immunoglobulin genes | 3/1829 | 11/10880 | 0.277790320666917 | 0.738243178131316 | 0.681940137377268 | MSH6/SAMHD1/MCM3AP | 3 | FALSE | FALSE |
| robust_down | BP | GO:0019370 | leukotriene biosynthetic process | 3/1829 | 11/10880 | 0.277790320666917 | 0.738243178131316 | 0.681940137377268 | GGT5/ALOX5AP/PLA2G5 | 3 | FALSE | FALSE |
| robust_down | BP | GO:0020027 | hemoglobin metabolic process | 3/1829 | 11/10880 | 0.277790320666917 | 0.738243178131316 | 0.681940137377268 | KLF4/CAT/ALAS1 | 3 | FALSE | FALSE |
| robust_down | BP | GO:0023035 | CD40 signaling pathway | 3/1829 | 11/10880 | 0.277790320666917 | 0.738243178131316 | 0.681940137377268 | TNIP2/RNF31/ITGA5 | 3 | FALSE | FALSE |
| robust_down | BP | GO:0030011 | maintenance of cell polarity | 3/1829 | 11/10880 | 0.277790320666917 | 0.738243178131316 | 0.681940137377268 | ATN1/DLG5/NCKAP1L | 3 | FALSE | FALSE |
| robust_down | BP | GO:0030540 | female genitalia development | 3/1829 | 11/10880 | 0.277790320666917 | 0.738243178131316 | 0.681940137377268 | AXL/TBX3/NPR2 | 3 | FALSE | FALSE |
| robust_down | BP | GO:0030903 | notochord development | 3/1829 | 11/10880 | 0.277790320666917 | 0.738243178131316 | 0.681940137377268 | EPHA2/TEAD2/ID3 | 3 | FALSE | FALSE |
| robust_down | BP | GO:0030948 | negative regulation of vascular endothelial growth facto | 3/1829 | 11/10880 | 0.277790320666917 | 0.738243178131316 | 0.681940137377268 | MMRN2/MMRN1/HGS | 3 | FALSE | FALSE |
| robust_down | BP | GO:0032352 | positive regulation of hormone metabolic process | 3/1829 | 11/10880 | 0.277790320666917 | 0.738243178131316 | 0.681940137377268 | EGR1/RDH10/NR5A2 | 3 | FALSE | FALSE |
| robust_down | BP | GO:0032717 | negative regulation of interleukin-8 production | 3/1829 | 11/10880 | 0.277790320666917 | 0.738243178131316 | 0.681940137377268 | KLF4/ANXA1/BCL3 | 3 | FALSE | FALSE |
| robust_down | BP | GO:0032966 | negative regulation of collagen biosynthetic process | 3/1829 | 11/10880 | 0.277790320666917 | 0.738243178131316 | 0.681940137377268 | KLF15/ERRFI1/GOT1 | 3 | FALSE | FALSE |
| robust_down | BP | GO:0034111 | negative regulation of homotypic cell-cell adhesion | 3/1829 | 11/10880 | 0.277790320666917 | 0.738243178131316 | 0.681940137377268 | PRKCD/TMX1/CD9 | 3 | FALSE | FALSE |
| robust_down | BP | GO:0034214 | protein hexamerization | 3/1829 | 11/10880 | 0.277790320666917 | 0.738243178131316 | 0.681940137377268 | LRRC8A/LRRC8C/TWNK | 3 | FALSE | FALSE |
| robust_down | BP | GO:0034350 | regulation of glial cell apoptotic process | 3/1829 | 11/10880 | 0.277790320666917 | 0.738243178131316 | 0.681940137377268 | AKAP12/PRKCD/CCL2 | 3 | FALSE | FALSE |
| robust_down | BP | GO:0034498 | early endosome to Golgi transport | 3/1829 | 11/10880 | 0.277790320666917 | 0.738243178131316 | 0.681940137377268 | STX5/RBSN/SNX8 | 3 | FALSE | FALSE |
| robust_down | BP | GO:0035461 | vitamin transmembrane transport | 3/1829 | 11/10880 | 0.277790320666917 | 0.738243178131316 | 0.681940137377268 | SLC5A6/SLC25A19/SLC19A2 | 3 | FALSE | FALSE |
| robust_down | BP | GO:0035641 | locomotory exploration behavior | 3/1829 | 11/10880 | 0.277790320666917 | 0.738243178131316 | 0.681940137377268 | NLGN2/DPP4/PRKCE | 3 | FALSE | FALSE |
| robust_down | BP | GO:0038180 | nerve growth factor signaling pathway | 3/1829 | 11/10880 | 0.277790320666917 | 0.738243178131316 | 0.681940137377268 | NGF/CD2AP/RAPGEF1 | 3 | FALSE | FALSE |
| robust_down | BP | GO:0040019 | positive regulation of embryonic development | 3/1829 | 11/10880 | 0.277790320666917 | 0.738243178131316 | 0.681940137377268 | RACK1/RBM19/OSR1 | 3 | FALSE | FALSE |
| robust_down | BP | GO:0042448 | progesterone metabolic process | 3/1829 | 11/10880 | 0.277790320666917 | 0.738243178131316 | 0.681940137377268 | AKR1C1/EGR1/AKR1C3 | 3 | FALSE | FALSE |
| robust_down | BP | GO:0044827 | host-mediated perturbation of viral genome replication | 3/1829 | 11/10880 | 0.277790320666917 | 0.738243178131316 | 0.681940137377268 | YTHDC2/TBC1D20/STOM | 3 | FALSE | FALSE |
| robust_down | BP | GO:0051127 | positive regulation of actin nucleation | 3/1829 | 11/10880 | 0.277790320666917 | 0.738243178131316 | 0.681940137377268 | GSN/WASF2/CYFIP1 | 3 | FALSE | FALSE |
| robust_down | BP | GO:0051341 | regulation of oxidoreductase activity | 3/1829 | 11/10880 | 0.277790320666917 | 0.738243178131316 | 0.681940137377268 | RFK/SZT2/GLA | 3 | FALSE | FALSE |
| robust_down | BP | GO:0051446 | positive regulation of meiotic cell cycle | 3/1829 | 11/10880 | 0.277790320666917 | 0.738243178131316 | 0.681940137377268 | YTHDC2/MSX1/NPR2 | 3 | FALSE | FALSE |
| robust_down | BP | GO:0055091 | phospholipid homeostasis | 3/1829 | 11/10880 | 0.277790320666917 | 0.738243178131316 | 0.681940137377268 | ABCA1/TLCD2/ABCG1 | 3 | FALSE | FALSE |
| robust_down | BP | GO:0060148 | positive regulation of post-transcriptional gene silencing | 3/1829 | 11/10880 | 0.277790320666917 | 0.738243178131316 | 0.681940137377268 | RIPK1/ZFP36/FMR1 | 3 | FALSE | FALSE |
| robust_down | BP | GO:0060628 | regulation of ER to Golgi vesicle-mediated transport | 3/1829 | 11/10880 | 0.277790320666917 | 0.738243178131316 | 0.681940137377268 | GAS1/RINT1/TBC1D20 | 3 | FALSE | FALSE |

| set | ONTOLOGY | ID | Description | GeneRatio | BgRatio | pvalue | p.adjust | qvalue | geneID | Count | contains_NPPA | contains_NPPB |
|---|---|---|---|---|---|---|---|---|---|---|---|---|
| robust_down | BP | GO:0061795 | Golgi lumen acidification | 3/1829 | 11/10880 | 0.277790320666917 | 0.738243178131316 | 0.681940137377268 | SLC9A7/ATP6AP2/ATP6V0A2 | 3 | FALSE | FALSE |
| robust_down | BP | GO:0070493 | thrombin-activated receptor signaling pathway | 3/1829 | 11/10880 | 0.277790320666917 | 0.738243178131316 | 0.681940137377268 | F2RL3/VPS54/MET | 3 | FALSE | FALSE |
| robust_down | BP | GO:0070828 | heterochromatin organization | 3/1829 | 11/10880 | 0.277790320666917 | 0.738243178131316 | 0.681940137377268 | SNAI1/PRDM16/MTHFR | 3 | FALSE | FALSE |
| robust_down | BP | GO:0072176 | nephric duct development | 3/1829 | 11/10880 | 0.277790320666917 | 0.738243178131316 | 0.681940137377268 | OSR1/PKD2/PKD1 | 3 | FALSE | FALSE |
| robust_down | BP | GO:0072189 | ureter development | 3/1829 | 11/10880 | 0.277790320666917 | 0.738243178131316 | 0.681940137377268 | SOX17/OSR1/NFIA | 3 | FALSE | FALSE |
| robust_down | BP | GO:0097084 | vascular associated smooth muscle cell development | 3/1829 | 11/10880 | 0.277790320666917 | 0.738243178131316 | 0.681940137377268 | HES1/NFATC4/ENG | 3 | FALSE | FALSE |
| robust_down | BP | GO:0097680 | double-strand break repair via classical nonhomologous | 3/1829 | 11/10880 | 0.277790320666917 | 0.738243178131316 | 0.681940137377268 | ERCC6L2/LIG4/TP53BP1 | 3 | FALSE | FALSE |
| robust_down | BP | GO:0098712 | L-glutamate import across plasma membrane | 3/1829 | 11/10880 | 0.277790320666917 | 0.738243178131316 | 0.681940137377268 | SLC1A1/CLN8/PSEN1 | 3 | FALSE | FALSE |
| robust_down | BP | GO:0098792 | xenophagy | 3/1829 | 11/10880 | 0.277790320666917 | 0.738243178131316 | 0.681940137377268 | CALCOCO2/OPTN/RNF31 | 3 | FALSE | FALSE |
| robust_down | BP | GO:1900370 | positive regulation of post-transcriptional gene silencin | 3/1829 | 11/10880 | 0.277790320666917 | 0.738243178131316 | 0.681940137377268 | RIPK1/ZFP36/FMR1 | 3 | FALSE | FALSE |
| robust_down | BP | GO:1901533 | negative regulation of hematopoietic progenitor cell diff | 3/1829 | 11/10880 | 0.277790320666917 | 0.738243178131316 | 0.681940137377268 | GATA2/HES1/HSPA9 | 3 | FALSE | FALSE |
| robust_down | BP | GO:1902170 | cellular response to reactive nitrogen species | 3/1829 | 11/10880 | 0.277790320666917 | 0.738243178131316 | 0.681940137377268 | FOXO1/CDK2/MAP3K5 | 3 | FALSE | FALSE |
| robust_down | BP | GO:1903441 | protein localization to ciliary membrane | 3/1829 | 11/10880 | 0.277790320666917 | 0.738243178131316 | 0.681940137377268 | WDR19/BBIP1/TUB | 3 | FALSE | FALSE |
| robust_down | BP | GO:1903975 | regulation of glial cell migration | 3/1829 | 11/10880 | 0.277790320666917 | 0.738243178131316 | 0.681940137377268 | CSF1/CERS2/NTN1 | 3 | FALSE | FALSE |
| robust_down | BP | GO:2000035 | regulation of stem cell division | 3/1829 | 11/10880 | 0.277790320666917 | 0.738243178131316 | 0.681940137377268 | SOX17/NCOA3/CDK2AP2 | 3 | FALSE | FALSE |
| robust_down | BP | GO:2000303 | regulation of ceramide biosynthetic process | 3/1829 | 11/10880 | 0.277790320666917 | 0.738243178131316 | 0.681940137377268 | PRKCD/ORMDL2/SAMD8 | 3 | FALSE | FALSE |
| robust_down | BP | GO:2000637 | positive regulation of miRNA-mediated gene silencing | 3/1829 | 11/10880 | 0.277790320666917 | 0.738243178131316 | 0.681940137377268 | RIPK1/ZFP36/FMR1 | 3 | FALSE | FALSE |
| robust_down | BP | GO:0002027 | regulation of heart rate | 16/1829 | 81/10880 | 0.279715358373861 | 0.74142952603858 | 0.684883474469948 | SREBF1/JUP/ADA/EPAS1/AKAP9/MYH6/SLC1A1/ATP2A | 16 | FALSE | FALSE |
| robust_down | BP | GO:0001947 | heart looping | 10/1829 | 48/10880 | 0.280078136620785 | 0.74142952603858 | 0.684883474469948 | SOX18/SOX17/DVL1/TBX3/TGFBR2/SMAD3/BBS7/PKD2/ | 10 | FALSE | FALSE |
| robust_down | BP | GO:0007566 | embryo implantation | 10/1829 | 48/10880 | 0.280078136620785 | 0.74142952603858 | 0.684883474469948 | MMP2/EMP2/ITGB4/SMAD3/ACVR1B/INTS1/ERRFI1/LA | 10 | FALSE | FALSE |
| robust_down | BP | GO:0021872 | forebrain generation of neurons | 10/1829 | 48/10880 | 0.280078136620785 | 0.74142952603858 | 0.684883474469948 | GATA2/LHX6/HES1/BMP2/ZMIZ1/RAC1/PSEN1/SECISBP | 10 | FALSE | FALSE |
| robust_down | BP | GO:0032637 | interleukin-8 production | 10/1829 | 48/10880 | 0.280078136620785 | 0.74142952603858 | 0.684883474469948 | KLF4/RELA/RIPK1/ANXA1/BCL3/BCL10/HYAL2/CD14/TL | 10 | FALSE | FALSE |
| robust_down | BP | GO:0032677 | regulation of interleukin-8 production | 10/1829 | 48/10880 | 0.280078136620785 | 0.74142952603858 | 0.684883474469948 | KLF4/RELA/RIPK1/ANXA1/BCL3/BCL10/HYAL2/CD14/TL | 10 | FALSE | FALSE |
| robust_down | BP | GO:0055008 | cardiac muscle tissue morphogenesis | 10/1829 | 48/10880 | 0.280078136620785 | 0.74142952603858 | 0.684883474469948 | TGFBR3/BMP2/MYH6/ENG/NAGLU/SMAD4/TGFBR1/DS[illegible] | 10 | FALSE | FALSE |
| robust_down | BP | GO:0090596 | sensory organ morphogenesis | 32/1829 | 171/10880 | 0.280140362351468 | 0.74142952603858 | 0.684883474469948 | GATA2/SPRY2/WDR19/SKI/MYO7A/ATF4/DVL1/TSKU/T[illegible] | 32 | FALSE | FALSE |
| robust_down | BP | GO:0050803 | regulation of synapse structure or activity | 42/1829 | 228/10880 | 0.280819620164443 | 0.741583166966946 | 0.685025397780451 | CLSTN2/NEGR1/MUSK/NLGN2/PTPN13/CYFIP1/PTPRS/B | 42 | FALSE | FALSE |
| robust_down | BP | GO:0002793 | positive regulation of peptide secretion | 14/1829 | 70/10880 | 0.28113412478429 | 0.741583166966946 | 0.685025397780451 | NLGN2/IRS2/DOC2B/RPH3AL/SYBU/RAC1/PCK2/RAB8B/ | 14 | FALSE | FALSE |
| robust_down | BP | GO:0007088 | regulation of mitotic nuclear division | 14/1829 | 70/10880 | 0.28113412478429 | 0.741583166966946 | 0.685025397780451 | ZW10/PDGFRB/CDK5RAP2/DUSP1/ANAPC5/MAD2L2/PH | 14 | FALSE | FALSE |
| robust_down | BP | GO:0048659 | smooth muscle cell proliferation | 21/1829 | 109/10880 | 0.281229243946232 | 0.741583166966946 | 0.685025397780451 | KLF4/MMP2/CTNNBIP1/PDGFRB/BMP2/APOD/FOXJ2/N[illegible] | 21 | FALSE | FALSE |
| robust_down | BP | GO:0032024 | positive regulation of insulin secretion | 12/1829 | 59/10880 | 0.281493629844236 | 0.741583166966946 | 0.685025397780451 | NLGN2/IRS2/DOC2B/RPH3AL/SYBU/RAC1/PCK2/LRRC8A | 12 | FALSE | FALSE |
| robust_down | BP | GO:0032609 | type II interferon production | 12/1829 | 59/10880 | 0.281493629844236 | 0.741583166966946 | 0.685025397780451 | AXL/RARA/BCL3/VSIR/ZC3H12A/IL1R1/IL18R1/IL27RA/C | 12 | FALSE | FALSE |
| robust_down | BP | GO:0032649 | regulation of type II interferon production | 12/1829 | 59/10880 | 0.281493629844236 | 0.741583166966946 | 0.685025397780451 | AXL/RARA/BCL3/VSIR/ZC3H12A/IL1R1/IL18R1/IL27RA/C | 12 | FALSE | FALSE |
| robust_down | BP | GO:0034308 | primary alcohol metabolic process | 12/1829 | 59/10880 | 0.281493629844236 | 0.741583166966946 | 0.685025397780451 | ADH1B/AKR1C1/CACNA1H/BMP2/ACSS1/TPK1/RDH10/R | 12 | FALSE | FALSE |
| robust_down | BP | GO:0042273 | ribosomal large subunit biogenesis | 12/1829 | 59/10880 | 0.281493629844236 | 0.741583166966946 | 0.685025397780451 | GTF3A/NPM1/RPL5/NIP7/WDR74/EBNA1BP2/PAK1IP1/[illegible] | 12 | FALSE | FALSE |
| robust_down | BP | GO:0005996 | monosaccharide metabolic process | 39/1829 | 211/10880 | 0.282117665029503 | 0.74284738267605 | 0.686193196494857 | IRS1/ZFP92/KBTBD2/IRS2/EP300/ATF4/ACACB/ENO1/ | 39 | FALSE | FALSE |
| robust_down | BP | GO:0061014 | positive regulation of mRNA catabolic process | 19/1829 | 98/10880 | 0.284347719248032 | 0.747084414648894 | 0.690107085916697 | ZFP36L2/TNKS1BP1/DIS3L2/CNOT10/YTHDF1/SAMD4B/ | 19 | FALSE | FALSE |
| robust_down | BP | GO:0051493 | regulation of cytoskeleton organization | 76/1829 | 424/10880 | 0.284810692000481 | 0.747084414648894 | 0.690107085916697 | GSN/GPSM2/WASF2/EPS8/CDC42EP2/CYFIP1/PLXNB1/ | 76 | FALSE | FALSE |
| robust_down | BP | GO:0001913 | T cell mediated cytotoxicity | 7/1829 | 32/10880 | 0.285176604621458 | 0.747084414648894 | 0.690107085916697 | CTSH/EMP2/AZGP1/EBAG9/CTSC/NECTIN2/NCKAP1L | 7 | FALSE | FALSE |
| robust_down | BP | GO:0006473 | protein acetylation | 7/1829 | 32/10880 | 0.285176604621458 | 0.747084414648894 | 0.690107085916697 | CREBBP/EP300/KLF15/FOXO1/BAG6/SIRT1/XBP1 | 7 | FALSE | FALSE |
| robust_down | BP | GO:0008206 | bile acid metabolic process | 7/1829 | 32/10880 | 0.285176604621458 | 0.747084414648894 | 0.690107085916697 | AKR1C1/NPC1/SIRT1/NR1D1/ERRFI1/OSBPL1A/NR5A2 | 7 | FALSE | FALSE |
| robust_down | BP | GO:0043331 | response to dsRNA | 7/1829 | 32/10880 | 0.285176604621458 | 0.747084414648894 | 0.690107085916697 | NPM1/RFTN1/DHX9/KCNJ8/NFKBIA/TICAM1/MAVS | 7 | FALSE | FALSE |
| robust_down | BP | GO:0050885 | neuromuscular process controlling balance | 7/1829 | 32/10880 | 0.285176604621458 | 0.747084414648894 | 0.690107085916697 | NLGN2/MYO7A/CLN8/TPP1/VPS13A/BCR/ALDH1A3 | 7 | FALSE | FALSE |
| robust_down | BP | GO:0060251 | regulation of glial cell proliferation | 7/1829 | 32/10880 | 0.285176604621458 | 0.747084414648894 | 0.690107085916697 | NEGR1/SKI/HES1/CERS2/PPP1CC/MECP2/NTN1 | 7 | FALSE | FALSE |
| robust_down | BP | GO:0060986 | endocrine hormone secretion | 7/1829 | 32/10880 | 0.285176604621458 | 0.747084414648894 | 0.690107085916697 | TBX3/AGTR1/RAB8B/PPARG/SMAD4/KDM5B/SELENOM | 7 | FALSE | FALSE |
| robust_down | BP | GO:1903426 | regulation of reactive oxygen species biosynthetic proce | 7/1829 | 32/10880 | 0.285176604621458 | 0.747084414648894 | 0.690107085916697 | HVCN1/SLC25A33/FOXO3/ABCB7/TLR4/RHOA/CD36 | 7 | FALSE | FALSE |
| robust_down | BP | GO:0045017 | glycerolipid biosynthetic process | 37/1829 | 200/10880 | 0.286564801439603 | 0.750339645232863 | 0.693114052262454 | SREBF1/C3/LPIN2/IP6K1/PIGH/DAGLA/INPP1/ACSL1/I | 37 | FALSE | FALSE |
| robust_down | BP | GO:0006820 | monoatomic anion transport | 17/1829 | 87/10880 | 0.287199123631258 | 0.750855953359652 | 0.693590983503191 | CLCN7/MCOLN1/SLC5A6/SLC4A7/SLC1A1/TCAF1/LRRC8[illegible] | 17 | FALSE | FALSE |
| robust_down | BP | GO:0016239 | positive regulation of macroautophagy | 17/1829 | 87/10880 | 0.287199123631258 | 0.750855953359652 | 0.693590983503191 | DCN/SNX30/TOM1/PIP4K2C/ULK1/SLC25A4/SIRT1/BNI | 17 | FALSE | FALSE |
| robust_down | BP | GO:0046887 | positive regulation of hormone secretion | 17/1829 | 87/10880 | 0.287199123631258 | 0.750855953359652 | 0.693590983503191 | NLGN2/IRS2/DOC2B/RPH3AL/SYBU/RAC1/PCK2/RAB8B | 17 | FALSE | FALSE |
| robust_down | BP | GO:0046390 | ribose phosphate biosynthetic process | 25/1829 | 132/10880 | 0.288213532919615 | 0.752744214462633 | 0.695335234007788 | PID1/ADA/RFK/ENO1/MT-ND1/ATIC/SLC25A13/MT-ND | 25 | FALSE | FALSE |
| robust_down | BP | GO:0051017 | actin filament bundle assembly | 25/1829 | 132/10880 | 0.288213532919615 | 0.752744214462633 | 0.695335234007788 | WASF2/EPS8/CORO2B/LPAR1/AIF1L/ARHGAP6/BAIAP2/ | 25 | FALSE | FALSE |
| robust_down | BP | GO:0060348 | bone development | 28/1829 | 149/10880 | 0.288589181954419 | 0.753343492710801 | 0.695888807549663 | ASXL1/FBLN5/SKI/PLXNB1/BMP2/RARA/TSKU/RFLNB/ | 28 | FALSE | FALSE |
| robust_down | BP | GO:0002456 | T cell mediated immunity | 15/1829 | 76/10880 | 0.289624393067803 | 0.755095114485748 | 0.697506839695742 | MALT1/ICAM1/CTSH/TNFRSF1B/EMP2/NFKBIZ/CD55/AZ | 15 | FALSE | FALSE |
| robust_down | BP | GO:0098656 | monoatomic anion transmembrane transport | 15/1829 | 76/10880 | 0.289624393067803 | 0.755095114485748 | 0.697506839695742 | CLCN7/MCOLN1/SLC5A6/SLC4A7/SLC1A1/TCAF1/LRRC8[illegible] | 15 | FALSE | FALSE |
| robust_down | BP | GO:0001881 | receptor recycling | 9/1829 | 43/10880 | 0.290518602656396 | 0.755095114485748 | 0.697506839695742 | SNX16/ANXA2/LDLR/PSEN1/KIF16B/ECE1/EPS15/OPTN/ | 9 | FALSE | FALSE |
| robust_down | BP | GO:0014015 | positive regulation of gliogenesis | 9/1829 | 43/10880 | 0.290518602656396 | 0.755095114485748 | 0.697506839695742 | RELA/HES1/TNFRSF1B/BMP2/RHEB/PPP1CC/MECP2/NT[illegible] | 9 | FALSE | FALSE |
| robust_down | BP | GO:0014037 | Schwann cell differentiation | 9/1829 | 43/10880 | 0.290518602656396 | 0.755095114485748 | 0.697506839695742 | RELA/SKI/ITGB4/RAF1/PLEC/PARD3/SOS1/PRX/LAMA2 | 9 | FALSE | FALSE |
| robust_down | BP | GO:0021879 | forebrain neuron differentiation | 9/1829 | 43/10880 | 0.290518602656396 | 0.755095114485748 | 0.697506839695742 | GATA2/LHX6/HES1/BMP2/ZMIZ1/RAC1/PSEN1/SECISBP | 9 | FALSE | FALSE |
| robust_down | BP | GO:0042733 | embryonic digit morphogenesis | 9/1829 | 43/10880 | 0.290518602656396 | 0.755095114485748 | 0.697506839695742 | CREBBP/TBX3/MSX1/OSR1/GNA12/ECE1/SMAD4/IFT14 | 9 | FALSE | FALSE |
| robust_down | BP | GO:0141060 | disruption of anatomical structure in another organism | 9/1829 | 43/10880 | 0.290518602656396 | 0.755095114485748 | 0.697506839695742 | C3/C1R/C1S/C7/CXCL2/PLA2G2A/C4A/FCN3/PIM1 | 9 | FALSE | FALSE |
| robust_down | BP | GO:0090174 | organelle membrane fusion | 20/1829 | 104/10880 | 0.29057900485644 | 0.755095114485748 | 0.697506839695742 | TOM1/STX5/ATL3/DOC2B/RPH3AL/STX8/ANKRD27/TGF | 20 | FALSE | FALSE |
| robust_down | BP | GO:0010232 | vascular transport | 13/1829 | 65/10880 | 0.291361425953469 | 0.755984606212601 | 0.698328493221809 | SLC5A6/SLC27A4/SLC1A5/SLC1A1/SLC22A3/ABCB1/SLC5 | 13 | FALSE | FALSE |

| set | ONTOLOGY | ID | Description | GeneRatio | BgRatio | pvalue | p.adjust | qvalue | geneID | Count | contains_NPPA | contains_NPPB |
|---|---|---|---|---|---|---|---|---|---|---|---|---|
| robust_down | BP | GO:0030330 | DNA damage response, signal transduction by p53 class | 13/1829 | 65/10880 | 0.291361425953469 | 0.755984606212601 | 0.698328493221809 | ZNF385A/KDM1A/SNAI1/NPM1/BCL3/PPM1D/SIRT1/MS | 13 | FALSE | FALSE |
| robust_down | BP | GO:0150104 | transport across blood-brain barrier | 13/1829 | 65/10880 | 0.291361425953469 | 0.755984606212601 | 0.698328493221809 | SLC5A6/SLC27A4/SLC1A5/SLC1A1/SLC22A3/ABCB1/SLC5 | 13 | FALSE | FALSE |
| robust_down | BP | GO:0032611 | interleukin-1 beta production | 11/1829 | 54/10880 | 0.291951151778555 | 0.755992103072811 | 0.698335418324584 | RELA/MALT1/ELF4/EGR1/ZC3H12A/SMAD3/ERRFI1/ARR | 11 | FALSE | FALSE |
| robust_down | BP | GO:0032651 | regulation of interleukin-1 beta production | 11/1829 | 54/10880 | 0.291951151778555 | 0.755992103072811 | 0.698335418324584 | RELA/MALT1/ELF4/EGR1/ZC3H12A/SMAD3/ERRFI1/ARR | 11 | FALSE | FALSE |
| robust_down | BP | GO:0038066 | p38MAPK cascade | 11/1829 | 54/10880 | 0.291951151778555 | 0.755992103072811 | 0.698335418324584 | SASH1/BMP2/DUSP1/ZC3H12A/ZFP36/MAP3K5/EZR/MA | 11 | FALSE | FALSE |
| robust_down | BP | GO:0070373 | negative regulation of ERK1 and ERK2 cascade | 11/1829 | 54/10880 | 0.291951151778555 | 0.755992103072811 | 0.698335418324584 | KLF4/SPRY2/DUSP1/NDRG2/EZR/ERRFI1/XBP1/SMAD4/T | 11 | FALSE | FALSE |
| robust_down | BP | GO:0061136 | regulation of proteasomal protein catabolic process | 32/1829 | 172/10880 | 0.292168820233089 | 0.756175756233604 | 0.698505064947013 | NUPR1/RACK1/KEAP1/DVL1/UBXN1/BAG6/ZER1/SIRT1/ | 32 | FALSE | FALSE |
| robust_down | BP | GO:0051170 | import into nucleus | 29/1829 | 155/10880 | 0.2928147617579 | 0.757007699963684 | 0.699273559446368 | JUP/EP300/POM121/ING1/IPO8/NPM1/PPP3CA/APOD/ | 29 | FALSE | FALSE |
| robust_down | BP | GO:0098742 | cell-cell adhesion via plasma-membrane adhesion molec | 29/1829 | 155/10880 | 0.2928147617579 | 0.757007699963684 | 0.699273559446368 | CLSTN2/KLF4/PCDHGC3/ICAM1/PTPRS/PCDHGB5/VCAM | 29 | FALSE | FALSE |
| robust_down | BP | GO:0060538 | skeletal muscle organ development | 26/1829 | 138/10880 | 0.292930982675642 | 0.757007699963684 | 0.699273559446368 | NEGR1/NUPR1/SKI/EP300/NACA/PPP3CA/MAFF/HIVEP3 | 26 | FALSE | FALSE |
| robust_down | BP | GO:0003171 | atrioventricular valve development | 6/1829 | 27/10880 | 0.295423141261791 | 0.758125222570722 | 0.700305852791895 | BMP2/TGFBR2/OLFM1/NAGLU/SMAD4/HEYL | 6 | FALSE | FALSE |
| robust_down | BP | GO:0007094 | mitotic spindle assembly checkpoint signaling | 6/1829 | 27/10880 | 0.295423141261791 | 0.758125222570722 | 0.700305852791895 | ZW10/CDK5RAP2/DUSP1/MAD2L2/IK/SPC24 | 6 | FALSE | FALSE |
| robust_down | BP | GO:0009226 | nucleotide-sugar biosynthetic process | 6/1829 | 27/10880 | 0.295423141261791 | 0.758125222570722 | 0.700305852791895 | UAP1/GFPT2/GNPDA2/SLC35C1/NANS/CMAS | 6 | FALSE | FALSE |
| robust_down | BP | GO:0014904 | myotube cell development | 6/1829 | 27/10880 | 0.295423141261791 | 0.758125222570722 | 0.700305852791895 | SKI/NACA/PPP3CA/PLEC/LARGE1/BIN3 | 6 | FALSE | FALSE |
| robust_down | BP | GO:0017145 | stem cell division | 6/1829 | 27/10880 | 0.295423141261791 | 0.758125222570722 | 0.700305852791895 | ZFP36L2/SOX17/NCOA3/CDK2AP2/THOC2/GNL3 | 6 | FALSE | FALSE |
| robust_down | BP | GO:0031076 | embryonic camera-type eye development | 6/1829 | 27/10880 | 0.295423141261791 | 0.758125222570722 | 0.700305852791895 | WDR19/RARA/SP3/RDH10/IFT140/ALDH1A3 | 6 | FALSE | FALSE |
| robust_down | BP | GO:0032350 | regulation of hormone metabolic process | 6/1829 | 27/10880 | 0.295423141261791 | 0.758125222570722 | 0.700305852791895 | BMP2/EGR1/ATP1A1/RDH10/AKR1C3/NR5A2 | 6 | FALSE | FALSE |
| robust_down | BP | GO:0034694 | response to prostaglandin | 6/1829 | 27/10880 | 0.295423141261791 | 0.758125222570722 | 0.700305852791895 | TGFBR3/GNAQ/AKAP8/PRKCE/AKR1C3/ACACA | 6 | FALSE | FALSE |
| robust_down | BP | GO:0048713 | regulation of oligodendrocyte differentiation | 6/1829 | 27/10880 | 0.295423141261791 | 0.758125222570722 | 0.700305852791895 | HES1/TNFRSF1B/RHEB/DAAM2/TNFRSF21/QKI | 6 | FALSE | FALSE |
| robust_down | BP | GO:0071173 | spindle assembly checkpoint signaling | 6/1829 | 27/10880 | 0.295423141261791 | 0.758125222570722 | 0.700305852791895 | ZW10/CDK5RAP2/DUSP1/MAD2L2/IK/SPC24 | 6 | FALSE | FALSE |
| robust_down | BP | GO:0071174 | mitotic spindle checkpoint signaling | 6/1829 | 27/10880 | 0.295423141261791 | 0.758125222570722 | 0.700305852791895 | ZW10/CDK5RAP2/DUSP1/MAD2L2/IK/SPC24 | 6 | FALSE | FALSE |
| robust_down | BP | GO:0090140 | regulation of mitochondrial fission | 6/1829 | 27/10880 | 0.295423141261791 | 0.758125222570722 | 0.700305852791895 | DCN/TMEM135/MFF/PPARG/MIEF1/BNIP3 | 6 | FALSE | FALSE |
| robust_down | BP | GO:0097028 | dendritic cell differentiation | 6/1829 | 27/10880 | 0.295423141261791 | 0.758125222570722 | 0.700305852791895 | LTBR/AXL/TGFBR2/PSEN1/CEBPB/RBPJ | 6 | FALSE | FALSE |
| robust_down | BP | GO:1902683 | regulation of receptor localization to synapse | 6/1829 | 27/10880 | 0.295423141261791 | 0.758125222570722 | 0.700305852791895 | DBN1/ARHGAP44/EPB41L3/OLFM1/VPS26B/ZDHHC2 | 6 | FALSE | FALSE |
| robust_down | BP | GO:0051896 | regulation of phosphatidylinositol 3-kinase/protein kinas | 40/1829 | 218/10880 | 0.296007808830617 | 0.75924750567654 | 0.7013425435708 | DCN/IRS1/KLF4/RACK1/SPRY2/EGFR/AXL/PTPN13/IRS2 | 40 | FALSE | FALSE |
| robust_down | BP | GO:0007259 | cell surface receptor signaling pathway via JAK-STAT | 16/1829 | 82/10880 | 0.297327428724663 | 0.762252855829944 | 0.704118686930047 | BRD2/STAT6/HES1/EP300/IL15RA/BCL3/HGS/RAC1/USP | 16 | FALSE | FALSE |
| robust_down | BP | GO:0050807 | regulation of synapse organization | 41/1829 | 224/10880 | 0.298947282742992 | 0.766024539022694 | 0.707602717979434 | CLSTN2/NEGR1/MUSK/NLGN2/PTPN13/CYFIP1/PTPRS/B | 41 | FALSE | FALSE |
| robust_down | BP | GO:0043523 | regulation of neuron apoptotic process | 34/1829 | 184/10880 | 0.299373985053342 | 0.766736652574489 | 0.70826052129916 | MMP2/NUPR1/PCDHGC3/AXL/OXR1/ATF4/RIPK1/NFATC | 34 | FALSE | FALSE |
| robust_down | BP | GO:0050764 | regulation of phagocytosis | 14/1829 | 71/10880 | 0.300163816200743 | 0.768377617924704 | 0.709776336371355 | GATA2/RACK1/C3/IL15RA/SYT7/TUB/C4A/CCL2/FCN3/C | 14 | FALSE | FALSE |
| robust_down | BP | GO:0009311 | oligosaccharide metabolic process | 8/1829 | 38/10880 | 0.301751531263939 | 0.768817413537098 | 0.710182590420452 | ST6GALNAC3/MPDU1/NPC1/FUT1/GLA/NAGA/MAN2B1 | 8 | FALSE | FALSE |
| robust_down | BP | GO:0030835 | negative regulation of actin filament depolymerization | 8/1829 | 38/10880 | 0.301751531263939 | 0.768817413537098 | 0.710182590420452 | GSN/EPS8/TMOD3/TMOD1/SPTBN1/TRIOBP/ADD1/FLII | 8 | FALSE | FALSE |
| robust_down | BP | GO:0071622 | regulation of granulocyte chemotaxis | 8/1829 | 38/10880 | 0.301751531263939 | 0.768817413537098 | 0.710182590420452 | CSF1/RAC1/DPP4/C3AR1/PTK2/CMKLR1/CCL2/NCKAP1L | 8 | FALSE | FALSE |
| robust_down | BP | GO:0071867 | response to monoamine | 8/1829 | 38/10880 | 0.301751531263939 | 0.768817413537098 | 0.710182590420452 | PALM/SLC1A1/GNA11/GSK3A/ARRB2/PRKD1/FLNA/MBD | 8 | FALSE | FALSE |
| robust_down | BP | GO:0090102 | cochlea development | 8/1829 | 38/10880 | 0.301751531263939 | 0.768817413537098 | 0.710182590420452 | GATA2/MYO7A/HES1/CECR2/DVL1/RAC1/NECTIN1/NECT | 8 | FALSE | FALSE |
| robust_down | BP | GO:1904645 | response to amyloid-beta | 8/1829 | 38/10880 | 0.301751531263939 | 0.768817413537098 | 0.710182590420452 | MMP2/APOB/ICAM1/VCAM1/PSEN1/FOXO3/TLR4/CD36 | 8 | FALSE | FALSE |
| robust_down | BP | GO:1903052 | positive regulation of proteolysis involved in protein cat | 22/1829 | 116/10880 | 0.301810690241514 | 0.768817413537098 | 0.710182590420452 | NUPR1/RACK1/KEAP1/DVL1/BAG6/ZER1/SIRT1/BBS7/P | 22 | FALSE | FALSE |
| robust_down | BP | GO:0021510 | spinal cord development | 12/1829 | 60/10880 | 0.302294542654335 | 0.768817413537098 | 0.710182590420452 | GATA2/PTCH1/VIT/PTPRS/MPST/DAAM2/IFT122/PKD2/[illegible] | 12 | FALSE | FALSE |
| robust_down | BP | GO:0032272 | negative regulation of protein polymerization | 12/1829 | 60/10880 | 0.302294542654335 | 0.768817413537098 | 0.710182590420452 | GSN/EPS8/TMOD3/PRKCD/TMOD1/TUBB4A/SPTBN1/TR | 12 | FALSE | FALSE |
| robust_down | BP | GO:0099565 | chemical synaptic transmission, postsynaptic | 12/1829 | 60/10880 | 0.302294542654335 | 0.768817413537098 | 0.710182590420452 | NLGN2/BAIAP2/UNC13B/DVL1/PPP3CA/S1PR2/MECP2/ | 12 | FALSE | FALSE |
| robust_down | BP | GO:0001708 | cell fate specification | 10/1829 | 49/10880 | 0.303185490247957 | 0.768817413537098 | 0.710182590420452 | SOX18/PTCH1/SOX17/MTA2/TBX3/PSEN1/NFIA/SMAD4 | 10 | FALSE | FALSE |
| robust_down | BP | GO:0032370 | positive regulation of lipid transport | 10/1829 | 49/10880 | 0.303185490247957 | 0.768817413537098 | 0.710182590420452 | PTCH1/PLTP/RXRA/ACSL1/ANXA2/SIRT1/ABCA1/PPARG/ | 10 | FALSE | FALSE |
| robust_down | BP | GO:0048278 | vesicle docking | 10/1829 | 49/10880 | 0.303185490247957 | 0.768817413537098 | 0.710182590420452 | STX5/UNC13B/STX8/RAB8A/RAB11A/STXBP3/STX3/EXO | 10 | FALSE | FALSE |
| robust_down | BP | GO:0061053 | somite development | 10/1829 | 49/10880 | 0.303185490247957 | 0.768817413537098 | 0.710182590420452 | WDR19/PTCH1/EP300/SMAD3/PALB2/PSEN1/MTHFD1/S | 10 | FALSE | FALSE |
| robust_down | BP | GO:0086002 | cardiac muscle cell action potential involved in contracti | 10/1829 | 49/10880 | 0.303185490247957 | 0.768817413537098 | 0.710182590420452 | JUP/SCN3A/DSG2/KCNJ8/ATP1A1/FLNA/GPD1L/KCND3/ | 10 | FALSE | FALSE |
| robust_down | BP | GO:0099518 | vesicle cytoskeletal trafficking | 10/1829 | 49/10880 | 0.303185490247957 | 0.768817413537098 | 0.710182590420452 | SYBU/AP3S2/MYO5C/KIF16B/FNBP1L/F8A1/NDEL1/HTT | 10 | FALSE | FALSE |
| robust_down | BP | GO:0016579 | protein deubiquitination | 17/1829 | 88/10880 | 0.304360706121124 | 0.768817413537098 | 0.710182590420452 | CREBBP/UBXN1/USP1/JOSD1/USP2/ZC3H12A/SPATA2/U | 17 | FALSE | FALSE |
| robust_down | BP | GO:0034502 | protein localization to chromosome | 17/1829 | 88/10880 | 0.304360706121124 | 0.768817413537098 | 0.710182590420452 | BRD2/ZW10/EP300/MCM8/XRCC5/MCM9/MDC1/INTS6/ | 17 | FALSE | FALSE |
| robust_down | BP | GO:0060840 | artery development | 17/1829 | 88/10880 | 0.304360706121124 | 0.768817413537098 | 0.710182590420452 | APOB/HES1/PDGFRB/ZMIZ1/TGFBR2/ACVRL1/LDLR/PKD | 17 | FALSE | FALSE |
| robust_down | BP | GO:0001835 | blastocyst hatching | 5/1829 | 22/10880 | 0.306154343601422 | 0.768817413537098 | 0.710182590420452 | RBBP8/HCFC1/PHF6/SLC25A34/SUV39H1 | 5 | FALSE | FALSE |
| robust_down | BP | GO:0002369 | T cell cytokine production | 5/1829 | 22/10880 | 0.306154343601422 | 0.768817413537098 | 0.710182590420452 | MALT1/TNFRSF1B/CD55/IL1R1/IL18R1 | 5 | FALSE | FALSE |
| robust_down | BP | GO:0002446 | neutrophil mediated immunity | 5/1829 | 22/10880 | 0.306154343601422 | 0.768817413537098 | 0.710182590420452 | ANXA3/JAGN1/STXBP3/BCR/ADAM17 | 5 | FALSE | FALSE |
| robust_down | BP | GO:0002724 | regulation of T cell cytokine production | 5/1829 | 22/10880 | 0.306154343601422 | 0.768817413537098 | 0.710182590420452 | MALT1/TNFRSF1B/CD55/IL1R1/IL18R1 | 5 | FALSE | FALSE |
| robust_down | BP | GO:0009649 | entrainment of circadian clock | 5/1829 | 22/10880 | 0.306154343601422 | 0.768817413537098 | 0.710182590420452 | GNAQ/USP2/PPP1CC/GNA11/PER1 | 5 | FALSE | FALSE |
| robust_down | BP | GO:0010575 | positive regulation of vascular endothelial growth factor | 5/1829 | 22/10880 | 0.306154343601422 | 0.768817413537098 | 0.710182590420452 | RELA/C3/ATF4/C3AR1/RORA | 5 | FALSE | FALSE |
| robust_down | BP | GO:0010758 | regulation of macrophage chemotaxis | 5/1829 | 22/10880 | 0.306154343601422 | 0.768817413537098 | 0.710182590420452 | CSF1/C3AR1/PTK2/CMKLR1/CCL2 | 5 | FALSE | FALSE |
| robust_down | BP | GO:0022038 | corpus callosum development | 5/1829 | 22/10880 | 0.306154343601422 | 0.768817413537098 | 0.710182590420452 | PTPRS/LPAR1/SZT2/TSKU/CORO1C | 5 | FALSE | FALSE |
| robust_down | BP | GO:0034390 | smooth muscle cell apoptotic process | 5/1829 | 22/10880 | 0.306154343601422 | 0.768817413537098 | 0.710182590420452 | BAG1/ATF4/FOXO1/SIRT1/PPARG | 5 | FALSE | FALSE |
| robust_down | BP | GO:0034472 | snRNA 3'-end processing | 5/1829 | 22/10880 | 0.306154343601422 | 0.768817413537098 | 0.710182590420452 | INTS1/INTS6/EXOSC6/INTS12/INTS8 | 5 | FALSE | FALSE |
| robust_down | BP | GO:0035188 | hatching | 5/1829 | 22/10880 | 0.306154343601422 | 0.768817413537098 | 0.710182590420452 | RBBP8/HCFC1/PHF6/SLC25A34/SUV39H1 | 5 | FALSE | FALSE |
| robust_down | BP | GO:0042461 | photoreceptor cell development | 5/1829 | 22/10880 | 0.306154343601422 | 0.768817413537098 | 0.710182590420452 | MYO7A/TOPORS/NAGLU/IFT140/NPHP4 | 5 | FALSE | FALSE |
| robust_down | BP | GO:0043369 | CD4-positive or CD8-positive, alpha-beta T cell lineage | 5/1829 | 22/10880 | 0.306154343601422 | 0.768817413537098 | 0.710182590420452 | BRD2/STAT6/EP300/BRD4/SOCS3 | 5 | FALSE | FALSE |
| robust_down | BP | GO:0045730 | respiratory burst | 5/1829 | 22/10880 | 0.306154343601422 | 0.768817413537098 | 0.710182590420452 | RAC1/CD55/CYBB/BCR/SELENOK | 5 | FALSE | FALSE |

| set | ONTOLOGY | ID | Description | GeneRatio | BgRatio | pvalue | p.adjust | qvalue | geneID | Count | contains_NPPA | contains_NPPB |
|---|---|---|---|---|---|---|---|---|---|---|---|---|
| robust_down | BP | GO:0045742 | positive regulation of epidermal growth factor receptor | 5/1829 | 22/10880 | 0.306154343601422 | 0.768817413537098 | 0.710182590420452 | SPRY2/SOS1/PLAUR/SHKBP1/ADAM17 | 5 | FALSE | FALSE |
| robust_down | BP | GO:0051016 | barbed-end actin filament capping | 5/1829 | 22/10880 | 0.306154343601422 | 0.768817413537098 | 0.710182590420452 | GSN/EPS8/TRIOBP/ADD1/FLII | 5 | FALSE | FALSE |
| robust_down | BP | GO:0051788 | response to misfolded protein | 5/1829 | 22/10880 | 0.306154343601422 | 0.768817413537098 | 0.710182590420452 | RXRA/UFD1/RARA/NCOA3/DNAJB12 | 5 | FALSE | FALSE |
| robust_down | BP | GO:0071684 | organism emergence from protective structure | 5/1829 | 22/10880 | 0.306154343601422 | 0.768817413537098 | 0.710182590420452 | RBBP8/HCFC1/PHF6/SLC25A34/SUV39H1 | 5 | FALSE | FALSE |
| robust_down | BP | GO:0090330 | regulation of platelet aggregation | 5/1829 | 22/10880 | 0.306154343601422 | 0.768817413537098 | 0.710182590420452 | MMRN1/PRKCD/TMX1/CD9/ADGRG1 | 5 | FALSE | FALSE |
| robust_down | BP | GO:1900027 | regulation of ruffle assembly | 5/1829 | 22/10880 | 0.306154343601422 | 0.768817413537098 | 0.710182590420452 | EPS8/ICAM1/RAC1/CORO1C/NDEL1 | 5 | FALSE | FALSE |
| robust_down | BP | GO:0016482 | cytosolic transport | 23/1829 | 122/10880 | 0.306899658094266 | 0.769563960175063 | 0.710872200743897 | STX5/RBSN/TMEM87A/HEATR5B/SYBU/SYT7/TBC1D10A | 23 | FALSE | FALSE |
| robust_down | BP | GO:0036294 | cellular response to decreased oxygen levels | 23/1829 | 122/10880 | 0.306899658094266 | 0.769563960175063 | 0.710872200743897 | JUND/VASN/ATF4/ENO1/EPAS1/FOS/SIRT1/BNIP3L/NO | 23 | FALSE | FALSE |
| robust_down | BP | GO:0043409 | negative regulation of MAPK cascade | 23/1829 | 122/10880 | 0.306899658094266 | 0.769563960175063 | 0.710872200743897 | KLF4/SPRY2/FOXO1/DUSP1/PRKCD/NDRG2/DUSP8/EZR/ | 23 | FALSE | FALSE |
| robust_down | BP | GO:0001938 | positive regulation of endothelial cell proliferation | 15/1829 | 77/10880 | 0.308083852974907 | 0.771407237307919 | 0.7125748980372 | GATA2/SP1/TEK/AGTR1/ACVRL1/SIRT1/NR4A1/AKT3/J | 15 | FALSE | FALSE |
| robust_down | BP | GO:0060996 | dendritic spine development | 15/1829 | 77/10880 | 0.308083852974907 | 0.771407237307919 | 0.7125748980372 | NLGN2/PTPRS/LPAR1/BAIAP2/LZTS3/DVL1/DBN1/RAC1 | 15 | FALSE | FALSE |
| robust_down | BP | GO:0071229 | cellular response to acid chemical | 15/1829 | 77/10880 | 0.308083852974907 | 0.771407237307919 | 0.7125748980372 | MMP2/EGFR/SH3BP4/EP300/BAIAP2/PDGFRA/CASTOR2 | 15 | FALSE | FALSE |
| robust_down | BP | GO:0006406 | mRNA export from nucleus | 13/1829 | 66/10880 | 0.311417210112747 | 0.776041390753692 | 0.716855621965375 | NUP214/HNRNPA2B1/THOC6/FMR1/NUP160/THOC5/D | 13 | FALSE | FALSE |
| robust_down | BP | GO:2001057 | reactive nitrogen species metabolic process | 13/1829 | 66/10880 | 0.311417210112747 | 0.776041390753692 | 0.716855621965375 | KLF4/SLC7A6/RAC1/GLA/ZC3H12A/SMAD3/PKD2/NFATC | 13 | FALSE | FALSE |
| robust_down | BP | GO:0043122 | regulation of canonical NF-kappaB signal transduction | 46/1829 | 254/10880 | 0.312327598302153 | 0.776041390753692 | 0.716855621965375 | LTBR/KLF4/RELA/MALT1/BIRC2/LPAR1/TNIP2/BIRC3/R | 46 | FALSE | FALSE |
| robust_down | BP | GO:0010828 | positive regulation of D-glucose transmembrane transpo | 7/1829 | 33/10880 | 0.313922038783623 | 0.776041390753692 | 0.716855621965375 | IRS1/IRS2/C3/KLF15/OSBPL8/RHOQ/MEF2A | 7 | FALSE | FALSE |
| robust_down | BP | GO:0032088 | negative regulation of NF-kappaB transcription factor ac | 7/1829 | 33/10880 | 0.313922038783623 | 0.776041390753692 | 0.716855621965375 | BCL3/SIRT1/BRMS1/ARRB2/CMKLR1/NFKBIA/SETD6 | 7 | FALSE | FALSE |
| robust_down | BP | GO:0051932 | synaptic transmission, GABAergic | 7/1829 | 33/10880 | 0.313922038783623 | 0.776041390753692 | 0.716855621965375 | NLGN2/RAC1/TPBG/PRKCE/VPS54/PLCL2/BEST1 | 7 | FALSE | FALSE |
| robust_down | BP | GO:1900087 | positive regulation of G1/S transition of mitotic cell cycle | 7/1829 | 33/10880 | 0.313922038783623 | 0.776041390753692 | 0.716855621965375 | EGFR/ANXA1/ADAMTS1/RGCC/CCND3/CUL4B/ADAM17 | 7 | FALSE | FALSE |
| robust_down | BP | GO:1902110 | positive regulation of mitochondrial membrane permeab | 7/1829 | 33/10880 | 0.313922038783623 | 0.776041390753692 | 0.716855621965375 | SLC25A4/BNIP3L/GSK3A/RHOT1/ACAA2/BNIP3/VDAC2 | 7 | FALSE | FALSE |
| robust_down | BP | GO:1902229 | regulation of intrinsic apoptotic signaling pathway in | 7/1829 | 33/10880 | 0.313922038783623 | 0.776041390753692 | 0.716855621965375 | ZNF385A/KDM1A/SNAI1/TPT1/SIRT1/HNRNPK/USP47 | 7 | FALSE | FALSE |
| robust_down | BP | GO:1990000 | amyloid fibril formation | 7/1829 | 33/10880 | 0.313922038783623 | 0.776041390753692 | 0.716855621965375 | GSN/RIPK1/LDLR/NUP153/FURIN/PSEN1/CD36 | 7 | FALSE | FALSE |
| robust_down | BP | GO:0000288 | nuclear-transcribed mRNA catabolic process, deadenyla | 11/1829 | 55/10880 | 0.314040964204461 | 0.776041390753692 | 0.716855621965375 | ZFP36L2/TNKS1BP1/CNOT10/SAMD4B/ZFP36/FMR1/DH | 11 | FALSE | FALSE |
| robust_down | BP | GO:0043113 | receptor clustering | 11/1829 | 55/10880 | 0.314040964204461 | 0.776041390753692 | 0.716855621965375 | GSN/MUSK/WDR19/NLGN2/SSNA1/DVL1/RAC1/DLG3/S[illegible] | 11 | FALSE | FALSE |
| robust_down | BP | GO:0060079 | excitatory postsynaptic potential | 11/1829 | 55/10880 | 0.314040964204461 | 0.776041390753692 | 0.716855621965375 | NLGN2/BAIAP2/DVL1/PPP3CA/S1PR2/MECP2/GSK3A/A | 11 | FALSE | FALSE |
| robust_down | BP | GO:1904892 | regulation of receptor signaling pathway via STAT | 11/1829 | 55/10880 | 0.314040964204461 | 0.776041390753692 | 0.716855621965375 | HES1/EP300/BCL3/HGS/GGNBP2/RAC1/USP1/DOT1L/PP | 11 | FALSE | FALSE |
| robust_down | BP | GO:0006935 | chemotaxis | 51/1829 | 283/10880 | 0.314097425913073 | 0.776041390753692 | 0.716855621965375 | MMP2/C3/LPAR1/VCAM1/CSF1/PDGFRB/PDGFRA/ANXA | 51 | FALSE | FALSE |
| robust_down | BP | GO:0042330 | taxis | 51/1829 | 283/10880 | 0.314097425913073 | 0.776041390753692 | 0.716855621965375 | MMP2/C3/LPAR1/VCAM1/CSF1/PDGFRB/PDGFRA/ANXA | 51 | FALSE | FALSE |
| robust_down | BP | GO:0002702 | positive regulation of production of molecular mediato | 16/1829 | 83/10880 | 0.315263371909775 | 0.776041390753692 | 0.716855621965375 | STAT6/MALT1/CD55/RIF1/BCL10/SIRT1/MAD2L2/IL1R1 | 16 | FALSE | FALSE |
| robust_down | BP | GO:0007080 | mitotic metaphase chromosome alignment | 9/1829 | 44/10880 | 0.315332170957087 | 0.776041390753692 | 0.716855621965375 | ZW10/SIRT1/RAB11A/HNRNPU/SEH1L/CHMP3/DCTN2/ | 9 | FALSE | FALSE |
| robust_down | BP | GO:0032506 | cytokinetic process | 9/1829 | 44/10880 | 0.315332170957087 | 0.776041390753692 | 0.716855621965375 | IST1/PLEC/RAB11A/CHMP3/SNX9/IQGAP1/ANXA11/MT | 9 | FALSE | FALSE |
| robust_down | BP | GO:0048009 | insulin-like growth factor receptor signaling pathway | 9/1829 | 44/10880 | 0.315332170957087 | 0.776041390753692 | 0.716855621965375 | IRS1/IRS2/BMP2/IGF2R/IGFBP4/RAF1/SOS1/PHIP/PDPK1 | 9 | FALSE | FALSE |
| robust_down | BP | GO:0050830 | defense response to Gram-positive bacterium | 9/1829 | 44/10880 | 0.315332170957087 | 0.776041390753692 | 0.716855621965375 | RNASE1/EPHA2/PLA2G2A/RNASE6/IL27RA/SEH1L/MPE | 9 | FALSE | FALSE |
| robust_down | BP | GO:0051496 | positive regulation of stress fiber assembly | 9/1829 | 44/10880 | 0.315332170957087 | 0.776041390753692 | 0.716855621965375 | LPAR1/SORBS3/RAC1/SMAD3/PPM1E/RGCC/TGFBR1/TE | 9 | FALSE | FALSE |
| robust_down | BP | GO:0051653 | spindle localization | 9/1829 | 44/10880 | 0.315332170957087 | 0.776041390753692 | 0.716855621965375 | GPSM2/SPRY2/ZW10/CDK5RAP2/MCPH1/GPSM1/NDEL1 | 9 | FALSE | FALSE |
| robust_down | BP | GO:0072348 | sulfur compound transport | 9/1829 | 44/10880 | 0.315332170957087 | 0.776041390753692 | 0.716855621965375 | SLC5A6/MGST1/SLC1A1/LRRC8A/LRRC8C/NFE2L1/SLC25 | 9 | FALSE | FALSE |
| robust_down | BP | GO:0022408 | negative regulation of cell-cell adhesion | 25/1829 | 134/10880 | 0.31619892353218 | 0.776041390753692 | 0.716855621965375 | KLF4/LRRC32/BMP2/ANXA1/PRKCD/VSIR/ZC3H12A/DLG | 25 | FALSE | FALSE |
| robust_down | BP | GO:0044706 | multi-multicellular organism process | 25/1829 | 134/10880 | 0.31619892353218 | 0.776041390753692 | 0.716855621965375 | MMP2/THBD/EMP2/RARA/SERPINA5/MAFF/ITGB4/FOS/ | 25 | FALSE | FALSE |
| robust_down | BP | GO:0051216 | cartilage development | 25/1829 | 134/10880 | 0.31619892353218 | 0.776041390753692 | 0.716855621965375 | PTH1R/SNAI1/BMP2/ZNF219/RARA/TSKU/THRA/SOX5/ | 25 | FALSE | FALSE |
| robust_down | BP | GO:0006906 | vesicle fusion | 19/1829 | 100/10880 | 0.31677762628707 | 0.776041390753692 | 0.716855621965375 | TOM1/STX5/DOC2B/RPH3AL/STX8/ANKRD27/TGFBRAP1 | 19 | FALSE | FALSE |
| robust_down | BP | GO:0034620 | cellular response to unfolded protein | 19/1829 | 100/10880 | 0.31677762628707 | 0.776041390753692 | 0.716855621965375 | RACK1/PARP6/ATF4/FUT1/SIRT1/EDEM2/CREBRF/MBTP | 19 | FALSE | FALSE |
| robust_down | BP | GO:0050806 | positive regulation of synaptic transmission | 19/1829 | 100/10880 | 0.31677762628707 | 0.776041390753692 | 0.716855621965375 | CLSTN2/NLGN2/PPP3CA/NFATC4/YTHDF1/SLC1A1/ADC | 19 | FALSE | FALSE |
| robust_down | BP | GO:0051606 | detection of stimulus | 19/1829 | 100/10880 | 0.31677762628707 | 0.776041390753692 | 0.716855621965375 | NMT2/JUP/TMEM87A/KCNIP2/CEP250/AZGP1/GNAQ/P[illegible] | 19 | FALSE | FALSE |
| robust_down | BP | GO:0062013 | positive regulation of small molecule metabolic process | 22/1829 | 117/10880 | 0.316919677431632 | 0.776041390753692 | 0.716855621965375 | PID1/SREBF1/IRS1/PTH1R/GPR146/IRS2/ENO1/FOXO1/ | 22 | FALSE | FALSE |
| robust_down | BP | GO:0001773 | myeloid dendritic cell activation | 4/1829 | 17/10880 | 0.317163432743504 | 0.776041390753692 | 0.716855621965375 | LTBR/TGFBR2/PSEN1/RBPJ | 4 | FALSE | FALSE |
| robust_down | BP | GO:0002726 | positive regulation of T cell cytokine production | 4/1829 | 17/10880 | 0.317163432743504 | 0.776041390753692 | 0.716855621965375 | MALT1/CD55/IL1R1/IL18R1 | 4 | FALSE | FALSE |
| robust_down | BP | GO:0006098 | pentose-phosphate shunt | 4/1829 | 17/10880 | 0.317163432743504 | 0.776041390753692 | 0.716855621965375 | ACACB/PRPS2/TALDO1/G6PD | 4 | FALSE | FALSE |
| robust_down | BP | GO:0009069 | serine family amino acid metabolic process | 4/1829 | 17/10880 | 0.317163432743504 | 0.776041390753692 | 0.716855621965375 | MPST/SHMT1/MTHFD1/CTH | 4 | FALSE | FALSE |
| robust_down | BP | GO:0010888 | negative regulation of lipid storage | 4/1829 | 17/10880 | 0.317163432743504 | 0.776041390753692 | 0.716855621965375 | ABCA1/PPARG/NFKBIA/ABCG1 | 4 | FALSE | FALSE |
| robust_down | BP | GO:0030325 | adrenal gland development | 4/1829 | 17/10880 | 0.317163432743504 | 0.776041390753692 | 0.716855621965375 | PBX1/PDGFRA/SMAD3/SMAD4 | 4 | FALSE | FALSE |
| robust_down | BP | GO:0038128 | ERBB2 signaling pathway | 4/1829 | 17/10880 | 0.317163432743504 | 0.776041390753692 | 0.716855621965375 | EGFR/AREG/RAF1/CPNE3 | 4 | FALSE | FALSE |
| robust_down | BP | GO:0046112 | nucleobase biosynthetic process | 4/1829 | 17/10880 | 0.317163432743504 | 0.776041390753692 | 0.716855621965375 | ADA/GMPS/SHMT1/CMPK1 | 4 | FALSE | FALSE |
| robust_down | BP | GO:0046628 | positive regulation of insulin receptor signaling pathway | 4/1829 | 17/10880 | 0.317163432743504 | 0.776041390753692 | 0.716855621965375 | IRS1/SIRT1/OSBPL8/ZBTB7B | 4 | FALSE | FALSE |
| robust_down | BP | GO:0061298 | retina vasculature development in camera-type eye | 4/1829 | 17/10880 | 0.317163432743504 | 0.776041390753692 | 0.716855621965375 | PDGFRB/PDGFRA/ACVRL1/LARGE1 | 4 | FALSE | FALSE |
| robust_down | BP | GO:0070525 | tRNA threonylcarbamoyladenosine metabolic process | 4/1829 | 17/10880 | 0.317163432743504 | 0.776041390753692 | 0.716855621965375 | GON7/MTO1/TPRKB/YRDC | 4 | FALSE | FALSE |
| robust_down | BP | GO:0090103 | cochlea morphogenesis | 4/1829 | 17/10880 | 0.317163432743504 | 0.776041390753692 | 0.716855621965375 | DVL1/RAC1/NECTIN1/NECTIN3 | 4 | FALSE | FALSE |
| robust_down | BP | GO:1902570 | protein localization to nucleolus | 4/1829 | 17/10880 | 0.317163432743504 | 0.776041390753692 | 0.716855621965375 | WRN/NPM1/GLUL/RRS1 | 4 | FALSE | FALSE |
| robust_down | BP | GO:1904996 | positive regulation of leukocyte adhesion to vascular en[illegible] | 4/1829 | 17/10880 | 0.317163432743504 | 0.776041390753692 | 0.716855621965375 | RELA/IRAK1/NFAT5/RHOA | 4 | FALSE | FALSE |
| robust_down | BP | GO:1990182 | exosomal secretion | 4/1829 | 17/10880 | 0.317163432743504 | 0.776041390753692 | 0.716855621965375 | HGS/SDCBP/RAB11A/ATP9A | 4 | FALSE | FALSE |
| robust_down | BP | GO:2000773 | negative regulation of cellular senescence | 4/1829 | 17/10880 | 0.317163432743504 | 0.776041390753692 | 0.716855621965375 | SIRT1/AKT3/BCL6/RBL1 | 4 | FALSE | FALSE |
| robust_down | BP | GO:0048762 | mesenchymal cell differentiation | 36/1829 | 197/10880 | 0.317675863814652 | 0.776926305760277 | 0.717673047820477 | SPRY2/VASN/KDM1A/HES1/ADAM15/LAMA5/TGFBR3/S | 36 | FALSE | FALSE |
| robust_down | BP | GO:0006913 | nucleocytoplasmic transport | 54/1829 | 301/10880 | 0.320556730317674 | 0.778461008473263 | 0.719090704508583 | MALT1/JUP/EP300/POM121/AHCTF1/NUP205/ING1/IP | 54 | FALSE | FALSE |

| set | ONTOLOGY | ID | Description | GeneRatio | BgRatio | pvalue | p.adjust | qvalue | geneID | Count | contains_NPPA | contains_NPPB |
|---|---|---|---|---|---|---|---|---|---|---|---|---|
| robust_down | BP | GO:0051169 | nuclear transport | 54/1829 | 301/10880 | 0.320556730317674 | 0.778461008473263 | 0.719090704508583 | MALT1/JUP/EP300/POM121/AHCTF1/NUP205/ING1/IP | 54 | FALSE | FALSE |
| robust_down | BP | GO:0040029 | epigenetic regulation of gene expression | 37/1829 | 203/10880 | 0.320687553385452 | 0.778461008473263 | 0.719090704508583 | KDM1A/EP300/MTA2/EHMT1/EPC1/RIF1/TET3/EGR1/P | 37 | FALSE | FALSE |
| robust_down | BP | GO:0007420 | brain development | 85/1829 | 481/10880 | 0.321338452297704 | 0.778461008473263 | 0.719090704508583 | GATA2/NEGR1/EGFR/KDM1A/AXL/PTCH1/SKI/LHX6/IR | 85 | FALSE | FALSE |
| robust_down | BP | GO:0007565 | female pregnancy | 23/1829 | 123/10880 | 0.321721378262539 | 0.778461008473263 | 0.719090704508583 | MMP2/THBD/EMP2/RARA/ITGB4/FOS/SMAD3/ACVR1B/ | 23 | FALSE | FALSE |
| robust_down | BP | GO:0048771 | tissue remodeling | 23/1829 | 123/10880 | 0.321721378262539 | 0.778461008473263 | 0.719090704508583 | PTH1R/MMP2/AXL/LGR4/CST3/EPAS1/PPP3CA/SYT7/A | 23 | FALSE | FALSE |
| robust_down | BP | GO:0030968 | endoplasmic reticulum unfolded protein response | 17/1829 | 89/10880 | 0.321814181106183 | 0.778461008473263 | 0.719090704508583 | RACK1/PARP6/ATF4/FUT1/SIRT1/EDEM2/CREBRF/MBTP | 17 | FALSE | FALSE |
| robust_down | BP | GO:0048660 | regulation of smooth muscle cell proliferation | 20/1829 | 106/10880 | 0.322301055573467 | 0.778461008473263 | 0.719090704508583 | KLF4/MMP2/CTNNBIP1/PDGFRB/BMP2/APOD/FOXJ2/N[illegible] | 20 | FALSE | FALSE |
| robust_down | BP | GO:0001954 | positive regulation of cell-matrix adhesion | 10/1829 | 50/10880 | 0.326738094055351 | 0.778461008473263 | 0.719090704508583 | JUP/TEK/CSF1/EMP2/RAC1/FUT1/PLPP3/SMAD3/UTRN/ | 10 | FALSE | FALSE |
| robust_down | BP | GO:0002931 | response to ischemia | 10/1829 | 50/10880 | 0.326738094055351 | 0.778461008473263 | 0.719090704508583 | RELA/CSF1/KCNJ11/EGR1/SOS1/MAP3K5/AQP3/PIK3CB | 10 | FALSE | FALSE |
| robust_down | BP | GO:0048255 | mRNA stabilization | 10/1829 | 50/10880 | 0.326738094055351 | 0.778461008473263 | 0.719090704508583 | ZFP36/SECISBP2/DHX9/HNRNPU/NRDE2/LARP1B/ZC3H1 | 10 | FALSE | FALSE |
| robust_down | BP | GO:1904705 | regulation of vascular associated smooth muscle cell pro | 10/1829 | 50/10880 | 0.326738094055351 | 0.778461008473263 | 0.719090704508583 | MMP2/FOXJ2/NDRG2/MAP3K5/PPARG/GNA12/ADAMTS | 10 | FALSE | FALSE |
| robust_down | BP | GO:0006359 | regulation of transcription by RNA polymerase III | 6/1829 | 28/10880 | 0.327226693461098 | 0.778461008473263 | 0.719090704508583 | SETD5/POLR3C/SF3B1/ICE1/BAZ1B/ELL | 6 | FALSE | FALSE |
| robust_down | BP | GO:0016486 | peptide hormone processing | 6/1829 | 28/10880 | 0.327226693461098 | 0.778461008473263 | 0.719090704508583 | DPP4/FURIN/ERO1B/ECE1/PCSK6/ATP6AP2 | 6 | FALSE | FALSE |
| robust_down | BP | GO:0021955 | central nervous system neuron axonogenesis | 6/1829 | 28/10880 | 0.327226693461098 | 0.778461008473263 | 0.719090704508583 | SZT2/TSKU/NR4A2/MYCBP2/NDEL1/FBXO45 | 6 | FALSE | FALSE |
| robust_down | BP | GO:0031577 | spindle checkpoint signaling | 6/1829 | 28/10880 | 0.327226693461098 | 0.778461008473263 | 0.719090704508583 | ZW10/CDK5RAP2/DUSP1/MAD2L2/IK/SPC24 | 6 | FALSE | FALSE |
| robust_down | BP | GO:0033028 | myeloid cell apoptotic process | 6/1829 | 28/10880 | 0.327226693461098 | 0.778461008473263 | 0.719090704508583 | ANXA1/THRA/SIRT1/PIK3CB/ADAM17/PLEKHO2 | 6 | FALSE | FALSE |
| robust_down | BP | GO:0042059 | negative regulation of epidermal growth factor receptor | 6/1829 | 28/10880 | 0.327226693461098 | 0.778461008473263 | 0.719090704508583 | GPRC5A/EGFR/ZFYVE28/PSEN1/ERRFI1/CBLB | 6 | FALSE | FALSE |
| robust_down | BP | GO:0050691 | regulation of defense response to virus by host | 6/1829 | 28/10880 | 0.327226693461098 | 0.778461008473263 | 0.719090704508583 | ZC3H12A/DHX9/RNF216/EIF2AK4/SELENOK/MAVS | 6 | FALSE | FALSE |
| robust_down | BP | GO:0070670 | response to interleukin-4 | 6/1829 | 28/10880 | 0.327226693461098 | 0.778461008473263 | 0.719090704508583 | STAT6/KEAP1/RPL3/FASN/MRC1/XBP1 | 6 | FALSE | FALSE |
| robust_down | BP | GO:0090207 | regulation of triglyceride metabolic process | 6/1829 | 28/10880 | 0.327226693461098 | 0.778461008473263 | 0.719090704508583 | SREBF1/C3/FUT1/SIRT1/LDLR/TMX1 | 6 | FALSE | FALSE |
| robust_down | BP | GO:0120178 | steroid hormone biosynthetic process | 6/1829 | 28/10880 | 0.327226693461098 | 0.778461008473263 | 0.719090704508583 | CACNA1H/BMP2/EGR1/HSD17B11/ATP1A1/NR5A2 | 6 | FALSE | FALSE |
| robust_down | BP | GO:0001768 | establishment of T cell polarity | 3/1829 | 12/10880 | 0.327669692873764 | 0.778461008473263 | 0.719090704508583 | GSN/ABL2/FLOT2 | 3 | FALSE | FALSE |
| robust_down | BP | GO:0001771 | immunological synapse formation | 3/1829 | 12/10880 | 0.327669692873764 | 0.778461008473263 | 0.719090704508583 | NCK2/CD2AP/GIT1 | 3 | FALSE | FALSE |
| robust_down | BP | GO:0002566 | somatic diversification of immune receptors via somatic | 3/1829 | 12/10880 | 0.327669692873764 | 0.778461008473263 | 0.719090704508583 | MSH6/SAMHD1/MCM3AP | 3 | FALSE | FALSE |
| robust_down | BP | GO:0006002 | fructose 6-phosphate metabolic process | 3/1829 | 12/10880 | 0.327669692873764 | 0.778461008473263 | 0.719090704508583 | GFPT2/TALDO1/NFE2L1 | 3 | FALSE | FALSE |
| robust_down | BP | GO:0007602 | phototransduction | 3/1829 | 12/10880 | 0.327669692873764 | 0.778461008473263 | 0.719090704508583 | NMT2/GNAQ/GNA11 | 3 | FALSE | FALSE |
| robust_down | BP | GO:0032048 | cardiolipin metabolic process | 3/1829 | 12/10880 | 0.327669692873764 | 0.778461008473263 | 0.719090704508583 | HADHA/MECP2/PTPMT1 | 3 | FALSE | FALSE |
| robust_down | BP | GO:0033623 | regulation of integrin activation | 3/1829 | 12/10880 | 0.327669692873764 | 0.778461008473263 | 0.719090704508583 | FBLIM1/FARP2/RAP1B | 3 | FALSE | FALSE |
| robust_down | BP | GO:0034260 | negative regulation of GTPase activity | 3/1829 | 12/10880 | 0.327669692873764 | 0.778461008473263 | 0.719090704508583 | SH3BP4/RRP1B/GPSM1 | 3 | FALSE | FALSE |
| robust_down | BP | GO:0035627 | ceramide transport | 3/1829 | 12/10880 | 0.327669692873764 | 0.778461008473263 | 0.719090704508583 | PLTP/ABCB1/SGPP1 | 3 | FALSE | FALSE |
| robust_down | BP | GO:0043518 | negative regulation of DNA damage response, signal tran | 3/1829 | 12/10880 | 0.327669692873764 | 0.778461008473263 | 0.719090704508583 | KDM1A/SNAI1/SIRT1 | 3 | FALSE | FALSE |
| robust_down | BP | GO:0043576 | regulation of respiratory gaseous exchange | 3/1829 | 12/10880 | 0.327669692873764 | 0.778461008473263 | 0.719090704508583 | NLGN2/MECP2/NR4A2 | 3 | FALSE | FALSE |
| robust_down | BP | GO:0043649 | dicarboxylic acid catabolic process | 3/1829 | 12/10880 | 0.327669692873764 | 0.778461008473263 | 0.719090704508583 | GLUL/GLUD1/GOT1 | 3 | FALSE | FALSE |
| robust_down | BP | GO:0045109 | intermediate filament organization | 3/1829 | 12/10880 | 0.327669692873764 | 0.778461008473263 | 0.719090704508583 | PLEC/DSP/AGFG2 | 3 | FALSE | FALSE |
| robust_down | BP | GO:0045579 | positive regulation of B cell differentiation | 3/1829 | 12/10880 | 0.327669692873764 | 0.778461008473263 | 0.719090704508583 | MMP14/XBP1/NCKAP1L | 3 | FALSE | FALSE |
| robust_down | BP | GO:0045822 | negative regulation of heart contraction | 3/1829 | 12/10880 | 0.327669692873764 | 0.778461008473263 | 0.719090704508583 | ZC3H12A/ATP2A2/ATP1A1 | 3 | FALSE | FALSE |
| robust_down | BP | GO:0046068 | cGMP metabolic process | 3/1829 | 12/10880 | 0.327669692873764 | 0.778461008473263 | 0.719090704508583 | NPR2/RORA/GUCY1A2 | 3 | FALSE | FALSE |
| robust_down | BP | GO:0046322 | negative regulation of fatty acid oxidation | 3/1829 | 12/10880 | 0.327669692873764 | 0.778461008473263 | 0.719090704508583 | ACACB/ACADVL/FMO2 | 3 | FALSE | FALSE |
| robust_down | BP | GO:0046512 | sphingosine biosynthetic process | 3/1829 | 12/10880 | 0.327669692873764 | 0.778461008473263 | 0.719090704508583 | ACER3/ACER2/SPTLC1 | 3 | FALSE | FALSE |
| robust_down | BP | GO:0046520 | sphingoid biosynthetic process | 3/1829 | 12/10880 | 0.327669692873764 | 0.778461008473263 | 0.719090704508583 | ACER3/ACER2/SPTLC1 | 3 | FALSE | FALSE |
| robust_down | BP | GO:0051290 | protein heterotetramerization | 3/1829 | 12/10880 | 0.327669692873764 | 0.778461008473263 | 0.719090704508583 | PKD2/PKD1/FARSA | 3 | FALSE | FALSE |
| robust_down | BP | GO:0060347 | heart trabecula formation | 3/1829 | 12/10880 | 0.327669692873764 | 0.778461008473263 | 0.719090704508583 | TEK/TGFBR3/ADAMTS1 | 3 | FALSE | FALSE |
| robust_down | BP | GO:0060438 | trachea development | 3/1829 | 12/10880 | 0.327669692873764 | 0.778461008473263 | 0.719090704508583 | EDA/RARA/TGFBR2 | 3 | FALSE | FALSE |
| robust_down | BP | GO:0061099 | negative regulation of protein tyrosine kinase activity | 3/1829 | 12/10880 | 0.327669692873764 | 0.778461008473263 | 0.719090704508583 | GPRC5A/ZFYVE28/ERRFI1 | 3 | FALSE | FALSE |
| robust_down | BP | GO:0070424 | regulation of nucleotide-binding domain, leucine rich re | 3/1829 | 12/10880 | 0.327669692873764 | 0.778461008473263 | 0.719090704508583 | BIRC2/BIRC3/TLR4 | 3 | FALSE | FALSE |
| robust_down | BP | GO:0071276 | cellular response to cadmium ion | 3/1829 | 12/10880 | 0.327669692873764 | 0.778461008473263 | 0.719090704508583 | DAXX/MT1E/CYBB | 3 | FALSE | FALSE |
| robust_down | BP | GO:0072376 | protein activation cascade | 3/1829 | 12/10880 | 0.327669692873764 | 0.778461008473263 | 0.719090704508583 | THBD/F8/FLNA | 3 | FALSE | FALSE |
| robust_down | BP | GO:0072537 | fibroblast activation | 3/1829 | 12/10880 | 0.327669692873764 | 0.778461008473263 | 0.719090704508583 | AKAP12/FAM114A1/RGCC | 3 | FALSE | FALSE |
| robust_down | BP | GO:0075509 | endocytosis involved in viral entry into host cell | 3/1829 | 12/10880 | 0.327669692873764 | 0.778461008473263 | 0.719090704508583 | DPP4/EPS15/SIGLEC1 | 3 | FALSE | FALSE |
| robust_down | BP | GO:0090136 | epithelial cell-cell adhesion | 3/1829 | 12/10880 | 0.327669692873764 | 0.778461008473263 | 0.719090704508583 | JUP/SERPINB8/DSP | 3 | FALSE | FALSE |
| robust_down | BP | GO:0090153 | regulation of sphingolipid biosynthetic process | 3/1829 | 12/10880 | 0.327669692873764 | 0.778461008473263 | 0.719090704508583 | PRKCD/ORMDL2/SAMD8 | 3 | FALSE | FALSE |
| robust_down | BP | GO:0097094 | craniofacial suture morphogenesis | 3/1829 | 12/10880 | 0.327669692873764 | 0.778461008473263 | 0.719090704508583 | FOXN3/MMP14/MEGF8 | 3 | FALSE | FALSE |
| robust_down | BP | GO:0098581 | detection of external biotic stimulus | 3/1829 | 12/10880 | 0.327669692873764 | 0.778461008473263 | 0.719090704508583 | NR4A1/TLR4/C4B | 3 | FALSE | FALSE |
| robust_down | BP | GO:1900153 | positive regulation of nuclear-transcribed mRNA catabo | 3/1829 | 12/10880 | 0.327669692873764 | 0.778461008473263 | 0.719090704508583 | ZFP36L2/ZFP36/PABPC1 | 3 | FALSE | FALSE |
| robust_down | BP | GO:1900748 | positive regulation of vascular endothelial growth factor | 3/1829 | 12/10880 | 0.327669692873764 | 0.778461008473263 | 0.719090704508583 | JCAD/ITGA5/ADGRG1 | 3 | FALSE | FALSE |
| robust_down | BP | GO:1902166 | negative regulation of intrinsic apoptotic signaling pa | 3/1829 | 12/10880 | 0.327669692873764 | 0.778461008473263 | 0.719090704508583 | ZNF385A/KDM1A/SIRT1 | 3 | FALSE | FALSE |
| robust_down | BP | GO:1902548 | negative regulation of cellular response to vascular endo | 3/1829 | 12/10880 | 0.327669692873764 | 0.778461008473263 | 0.719090704508583 | DCN/SPRY2/PIK3CB | 3 | FALSE | FALSE |
| robust_down | BP | GO:1903428 | positive regulation of reactive oxygen species biosynthet | 3/1829 | 12/10880 | 0.327669692873764 | 0.778461008473263 | 0.719090704508583 | FOXO3/TLR4/CD36 | 3 | FALSE | FALSE |
| robust_down | BP | GO:1903429 | regulation of cell maturation | 3/1829 | 12/10880 | 0.327669692873764 | 0.778461008473263 | 0.719090704508583 | RAC1/NGF/NPR2 | 3 | FALSE | FALSE |
| robust_down | BP | GO:1903939 | regulation of TORC2 signaling | 3/1829 | 12/10880 | 0.327669692873764 | 0.778461008473263 | 0.719090704508583 | EP300/DEPTOR/NCKAP1L | 3 | FALSE | FALSE |
| robust_down | BP | GO:2000622 | regulation of nuclear-transcribed mRNA catabolic proce | 3/1829 | 12/10880 | 0.327669692873764 | 0.778461008473263 | 0.719090704508583 | SECISBP2/SYNCRIP/PABPC1 | 3 | FALSE | FALSE |
| robust_down | BP | GO:0050779 | RNA destabilization | 18/1829 | 95/10880 | 0.327825758103554 | 0.778472871662496 | 0.719101662936829 | ZFP36L2/TNFRSF1B/TNKS1BP1/DIS3L2/CNOT10/YTHDF | 18 | FALSE | FALSE |

| set | ONTOLOGY | ID | Description | GeneRatio | BgRatio | pvalue | p.adjust | qvalue | geneID | Count | contains_NPPA | contains_NPPB |
|---|---|---|---|---|---|---|---|---|---|---|---|---|
| robust_down | BP | GO:0000184 | nuclear-transcribed mRNA catabolic process, nonsense- | 8/1829 | 39/10880 | 0.328571778674817 | 0.778808820382397 | 0.719411990106774 | ZC3H12A/SECISBP2/SMG7/UPF2/SYNCRIP/PABPC1/SMG | 8 | FALSE | FALSE |
| robust_down | BP | GO:0002763 | positive regulation of myeloid leukocyte differentiation | 8/1829 | 39/10880 | 0.328571778674817 | 0.778808820382397 | 0.719411990106774 | KLF10/CTNNBIP1/RIPK1/CSF1/PPP3CA/FOS/CORO1C/SL | 8 | FALSE | FALSE |
| robust_down | BP | GO:0010824 | regulation of centrosome duplication | 8/1829 | 39/10880 | 0.328571778674817 | 0.778808820382397 | 0.719411990106774 | CDK5RAP2/NPM1/SIRT1/POC1B/CHMP3/FBXW5/CEP76/ | 8 | FALSE | FALSE |
| robust_down | BP | GO:0071902 | positive regulation of protein serine/threonine kinase ac | 8/1829 | 39/10880 | 0.328571778674817 | 0.778808820382397 | 0.719411990106774 | SASH1/PDGFRB/SIRT1/MAP3K4/PDGFB/PIM1/FLT1/RHO | 8 | FALSE | FALSE |
| robust_down | BP | GO:0016241 | regulation of macroautophagy | 32/1829 | 175/10880 | 0.329293858820547 | 0.780161496322887 | 0.720661502522209 | DCN/SREBF1/SNX30/NUPR1/TOM1/ATP6V0A1/TBC1D25 | 32 | FALSE | FALSE |
| robust_down | BP | GO:0031929 | TOR signaling | 29/1829 | 158/10880 | 0.331995052093371 | 0.786199679888393 | 0.72623917645425 | SH3BP4/EP300/EIF4EBP2/RPS6KA5/SZT2/DEPTOR/NPC | 29 | FALSE | FALSE |
| robust_down | BP | GO:0045807 | positive regulation of endocytosis | 22/1829 | 118/10880 | 0.332242216110768 | 0.786423582737155 | 0.726446003071775 | GATA2/AXL/C3/IL15RA/PPP3CA/ANXA2/TBC1D5/ANKFY | 22 | FALSE | FALSE |
| robust_down | BP | GO:0031623 | receptor internalization | 19/1829 | 101/10880 | 0.333370670044453 | 0.78790496171523 | 0.727814402826411 | AP2A2/LPAR1/HGS/ANXA2/VAC14/RNF220/TBC1D5/RA | 19 | FALSE | FALSE |
| robust_down | BP | GO:0050921 | positive regulation of chemotaxis | 19/1829 | 101/10880 | 0.333370670044453 | 0.78790496171523 | 0.727814402826411 | LPAR1/CSF1/PDGFRB/PDGFRA/RAC1/SMAD3/TPBG/CRE | 19 | FALSE | FALSE |
| robust_down | BP | GO:0005976 | polysaccharide metabolic process | 16/1829 | 84/10880 | 0.333479666505127 | 0.78790496171523 | 0.727814402826411 | IRS1/CHST7/IRS2/NPC1/PPP1CC/PYGL/NR1D1/GSK3A/ | 16 | FALSE | FALSE |
| robust_down | BP | GO:0090398 | cellular senescence | 16/1829 | 84/10880 | 0.333479666505127 | 0.78790496171523 | 0.727814402826411 | PRELP/MORC3/WRN/NPM1/ZMIZ1/TBX3/PRKCD/SIRT1/ | 16 | FALSE | FALSE |
| robust_down | BP | GO:0050900 | leukocyte migration | 42/1829 | 233/10880 | 0.334237997450222 | 0.789334739166359 | 0.729135136509193 | MMP2/EPS8/ICAM1/C3/JAGN1/VCAM1/ADA/CSF1/LYVE | 42 | FALSE | FALSE |
| robust_down | BP | GO:0050866 | negative regulation of cell activation | 26/1829 | 141/10880 | 0.334512747455995 | 0.789621707577069 | 0.729400218914583 | AXL/LRRC32/THBD/PDGFRA/ANXA1/PRKCD/VSIR/PKN1/ | 26 | FALSE | FALSE |
| robust_down | BP | GO:0003179 | heart valve morphogenesis | 11/1829 | 56/10880 | 0.336505345479508 | 0.793598190048469 | 0.733073429969088 | ADAMTS5/SNAI1/BMP2/TGFBR2/FAM114A1/OLFM1/NA | 11 | FALSE | FALSE |
| robust_down | BP | GO:0006383 | transcription by RNA polymerase III | 11/1829 | 56/10880 | 0.336505345479508 | 0.793598190048469 | 0.733073429969088 | GTF3A/SETD5/GTF3C2/POLR3C/SF3B1/POLR3B/ICE1/BA | 11 | FALSE | FALSE |
| robust_down | BP | GO:0046488 | phosphatidylinositol metabolic process | 23/1829 | 124/10880 | 0.336741129360672 | 0.793790960473715 | 0.733251498516376 | IP6K1/PIGH/INPP1/IMPA2/PIP4K2C/MTMR14/PIK3R4/V | 23 | FALSE | FALSE |
| robust_down | BP | GO:0070646 | protein modification by small protein removal | 20/1829 | 107/10880 | 0.338508470596674 | 0.797592203468066 | 0.736762834952065 | CREBBP/UBXN1/USP1/JOSD1/USP2/ZC3H12A/SPATA2/U | 20 | FALSE | FALSE |
| robust_down | BP | GO:0000041 | transition metal ion transport | 14/1829 | 73/10880 | 0.339229193493164 | 0.797596796977887 | 0.736767078132106 | SCARA5/MCOLN1/STEAP4/SLC1A1/SLC39A1/TCN2/NECT | 14 | FALSE | FALSE |
| robust_down | BP | GO:0032760 | positive regulation of tumor necrosis factor production | 14/1829 | 73/10880 | 0.339229193493164 | 0.797596796977887 | 0.736767078132106 | AKAP12/RIPK1/NFATC4/PSEN1/DHX9/NRDC/CD14/CYB | 14 | FALSE | FALSE |
| robust_down | BP | GO:0120034 | positive regulation of plasma membrane bounded cell p | 17/1829 | 90/10880 | 0.339519972104371 | 0.797596796977887 | 0.736767078132106 | WASF2/PALM/EPS8/CDC42EP2/CYFIP1/LPAR1/RAC1/FM | 17 | FALSE | FALSE |
| robust_down | BP | GO:0009953 | dorsal/ventral pattern formation | 9/1829 | 45/10880 | 0.340566066713921 | 0.797596796977887 | 0.736767078132106 | WDR19/PTCH1/GPR161/ACVRL1/IFT122/RNF220/PSEN1 | 9 | FALSE | FALSE |
| robust_down | BP | GO:0051646 | mitochondrion localization | 9/1829 | 45/10880 | 0.340566066713921 | 0.797596796977887 | 0.736767078132106 | SYBU/MARK2/CLUH/RHOT1/NECTIN2/PKD1/MARK1/LR | 9 | FALSE | FALSE |
| robust_down | BP | GO:0060113 | inner ear receptor cell differentiation | 9/1829 | 45/10880 | 0.340566066713921 | 0.797596796977887 | 0.736767078132106 | MYO7A/HES1/CECR2/TSKU/SLC4A7/RAC1/NAGLU/TRIO | 9 | FALSE | FALSE |
| robust_down | BP | GO:0072583 | clathrin-dependent endocytosis | 9/1829 | 45/10880 | 0.340566066713921 | 0.797596796977887 | 0.736767078132106 | AP2A2/STON1/ITSN2/FNBP1L/SIGLEC1/PIK3CB/SLC9B2 | 9 | FALSE | FALSE |
| robust_down | BP | GO:0009411 | response to UV | 24/1829 | 130/10880 | 0.340969708842376 | 0.797596796977887 | 0.736767078132106 | MMP2/RELA/EGFR/KDM1A/WRN/CREBBP/EP300/ATF4/ | 24 | FALSE | FALSE |
| robust_down | BP | GO:0006353 | DNA-templated transcription termination | 5/1829 | 23/10880 | 0.341942535932414 | 0.797596796977887 | 0.736767078132106 | SSU72/XRN2/DHX9/MAZ/SETX | 5 | FALSE | FALSE |
| robust_down | BP | GO:0006476 | protein deacetylation | 5/1829 | 23/10880 | 0.341942535932414 | 0.797596796977887 | 0.736767078132106 | EP300/TPPP/SIRT1/BRMS1/FLNA | 5 | FALSE | FALSE |
| robust_down | BP | GO:0006488 | dolichol-linked oligosaccharide biosynthetic process | 5/1829 | 23/10880 | 0.341942535932414 | 0.797596796977887 | 0.736767078132106 | ALG12/MPDU1/ALG5/ALG8/ALG11 | 5 | FALSE | FALSE |
| robust_down | BP | GO:0010165 | response to X-ray | 5/1829 | 23/10880 | 0.341942535932414 | 0.797596796977887 | 0.736767078132106 | THBD/LCN10/IKBIP/LIG4/TP53BP1 | 5 | FALSE | FALSE |
| robust_down | BP | GO:0035024 | negative regulation of Rho protein signal transduction | 5/1829 | 23/10880 | 0.341942535932414 | 0.797596796977887 | 0.736767078132106 | RIPOR1/ABL2/BCL6/MET/ITGA3 | 5 | FALSE | FALSE |
| robust_down | BP | GO:0035331 | negative regulation of hippo signaling | 5/1829 | 23/10880 | 0.341942535932414 | 0.797596796977887 | 0.736767078132106 | SIRT1/DLG5/MARK3/STRN4/WWC3 | 5 | FALSE | FALSE |
| robust_down | BP | GO:0036499 | PERK-mediated unfolded protein response | 5/1829 | 23/10880 | 0.341942535932414 | 0.797596796977887 | 0.736767078132106 | ATF4/AKT3/NCK1/NCK2/ATAD3A | 5 | FALSE | FALSE |
| robust_down | BP | GO:0045840 | positive regulation of mitotic nuclear division | 5/1829 | 23/10880 | 0.341942535932414 | 0.797596796977887 | 0.736767078132106 | PDGFRB/ANAPC5/PHIP/NSMCE2/PDGFB | 5 | FALSE | FALSE |
| robust_down | BP | GO:0051156 | glucose 6-phosphate metabolic process | 5/1829 | 23/10880 | 0.341942535932414 | 0.797596796977887 | 0.736767078132106 | ACACB/PRPS2/TALDO1/G6PD/NFE2L1 | 5 | FALSE | FALSE |
| robust_down | BP | GO:0061036 | positive regulation of cartilage development | 5/1829 | 23/10880 | 0.341942535932414 | 0.797596796977887 | 0.736767078132106 | BMP2/ZNF219/SOX5/ACVRL1/SMAD3 | 5 | FALSE | FALSE |
| robust_down | BP | GO:0098926 | postsynaptic signal transduction | 5/1829 | 23/10880 | 0.341942535932414 | 0.797596796977887 | 0.736767078132106 | RELA/GNAQ/GNA11/ARRB2/LARGE1 | 5 | FALSE | FALSE |
| robust_down | BP | GO:1905207 | regulation of cardiocyte differentiation | 5/1829 | 23/10880 | 0.341942535932414 | 0.797596796977887 | 0.736767078132106 | EGFR/SOX17/BMP2/ARRB2/SMAD4 | 5 | FALSE | FALSE |
| robust_down | BP | GO:0051402 | neuron apoptotic process | 41/1829 | 228/10880 | 0.342866721689626 | 0.797596796977887 | 0.736767078132106 | MMP2/NUPR1/PCDHGC3/AXL/OXR1/ATF4/RIPK1/ATN1/ | 41 | FALSE | FALSE |
| robust_down | BP | GO:0010463 | mesenchymal cell proliferation | 7/1829 | 34/10880 | 0.343153910130017 | 0.797596796977887 | 0.736767078132106 | IRS2/PHF14/CTNNBIP1/BMP2/TGFBR2/MSX1/OSR1 | 7 | FALSE | FALSE |
| robust_down | BP | GO:0010719 | negative regulation of epithelial to mesenchymal transit | 7/1829 | 34/10880 | 0.343153910130017 | 0.797596796977887 | 0.736767078132106 | SPRY2/VASN/DSG2/MAD2L2/USF3/SPRED2/MARK1 | 7 | FALSE | FALSE |
| robust_down | BP | GO:0033144 | negative regulation of intracellular steroid hormone rec | 7/1829 | 34/10880 | 0.343153910130017 | 0.797596796977887 | 0.736767078132106 | SIRT1/NCOR2/CREBRF/KANK2/PER1/RHOA/HEYL | 7 | FALSE | FALSE |
| robust_down | BP | GO:0045324 | late endosome to vacuole transport | 7/1829 | 34/10880 | 0.343153910130017 | 0.797596796977887 | 0.736767078132106 | PTPN23/HGS/VPS37C/PIK3R4/UBAP1/CHMP3/STAM2 | 7 | FALSE | FALSE |
| robust_down | BP | GO:0048538 | thymus development | 7/1829 | 34/10880 | 0.343153910130017 | 0.797596796977887 | 0.736767078132106 | ASXL1/HES1/PBX1/MAFB/RAF1/PSEN1/TGFBR1 | 7 | FALSE | FALSE |
| robust_down | BP | GO:0061900 | glial cell activation | 7/1829 | 34/10880 | 0.343153910130017 | 0.797596796977887 | 0.736767078132106 | CALHM2/LDLR/PSEN1/NR1D1/NAGLU/CTSC/KCNJ8 | 7 | FALSE | FALSE |
| robust_down | BP | GO:0071870 | cellular response to catecholamine stimulus | 7/1829 | 34/10880 | 0.343153910130017 | 0.797596796977887 | 0.736767078132106 | PALM/SLC1A1/GNA11/GSK3A/ARRB2/PRKD1/FLNA | 7 | FALSE | FALSE |
| robust_down | BP | GO:0086005 | ventricular cardiac muscle cell action potential | 7/1829 | 34/10880 | 0.343153910130017 | 0.797596796977887 | 0.736767078132106 | JUP/DSG2/KCNJ8/GPD1L/KCND3/DSP/RYR2 | 7 | FALSE | FALSE |
| robust_down | BP | GO:0090329 | regulation of DNA-templated DNA replication | 7/1829 | 34/10880 | 0.343153910130017 | 0.797596796977887 | 0.736767078132106 | CDK2/ENDOG/TP53BP1/METTL4/BCL6/INO80/E2F8 | 7 | FALSE | FALSE |
| robust_down | BP | GO:0002444 | myeloid leukocyte mediated immunity | 12/1829 | 62/10880 | 0.345001203151848 | 0.799146762901273 | 0.738198833962751 | GATA2/C3/ANXA3/JAGN1/PDPK1/STXBP3/SERPINB9/V | 12 | FALSE | FALSE |
| robust_down | BP | GO:0006635 | fatty acid beta-oxidation | 12/1829 | 62/10880 | 0.345001203151848 | 0.799146762901273 | 0.738198833962751 | IRS1/IRS2/HSD17B4/ACACB/ACADVL/HADHA/LONP2/C | 12 | FALSE | FALSE |
| robust_down | BP | GO:0007492 | endoderm development | 12/1829 | 62/10880 | 0.345001203151848 | 0.799146762901273 | 0.738198833962751 | MMP2/EP300/SOX17/DUSP1/SMAD3/MMP14/LAMB1/K | 12 | FALSE | FALSE |
| robust_down | BP | GO:0051588 | regulation of neurotransmitter transport | 12/1829 | 62/10880 | 0.345001203151848 | 0.799146762901273 | 0.738198833962751 | DVL1/PPP3CA/SYN1/CASK/ATP2A2/NGF/STXBP5/FMR1/ | 12 | FALSE | FALSE |
| robust_down | BP | GO:0098659 | inorganic cation import across plasma membrane | 12/1829 | 62/10880 | 0.345001203151848 | 0.799146762901273 | 0.738198833962751 | SLC9A7/SLC5A6/CACNA1H/PPP3CA/KCNJ11/KCNJ12/HC | 12 | FALSE | FALSE |
| robust_down | BP | GO:0099587 | inorganic ion import across plasma membrane | 12/1829 | 62/10880 | 0.345001203151848 | 0.799146762901273 | 0.738198833962751 | SLC9A7/SLC5A6/CACNA1H/PPP3CA/KCNJ11/KCNJ12/HC | 12 | FALSE | FALSE |
| robust_down | BP | GO:0007416 | synapse assembly | 33/1829 | 182/10880 | 0.345010493600327 | 0.799146762901273 | 0.738198833962751 | CLSTN2/NEGR1/MUSK/NLGN2/PTPN13/PLXNB1/PTPRS/ | 33 | FALSE | FALSE |
| robust_down | BP | GO:0006959 | humoral immune response | 18/1829 | 96/10880 | 0.345061429740992 | 0.799146762901273 | 0.738198833962751 | SERPING1/C3/C1R/C1S/BCL3/CD55/C7/CFH/CXCL2/C1RL | 18 | FALSE | FALSE |
| robust_down | BP | GO:0002757 | immune response-activating signaling pathway | 68/1829 | 385/10880 | 0.345440053036523 | 0.799664237779517 | 0.738676842971182 | PEPD/RELA/MALT1/C3/PTPRS/CREBBP/BIRC2/GPATCH3 | 68 | FALSE | FALSE |
| robust_down | BP | GO:0071346 | cellular response to type II interferon | 15/1829 | 79/10880 | 0.34589445067661 | 0.799997353831495 | 0.738984553510172 | GSN/CDC42EP2/STX8/RAF1/MRC1/PPARG/STXBP4/CDC4 | 15 | FALSE | FALSE |
| robust_down | BP | GO:0071774 | response to fibroblast growth factor | 15/1829 | 79/10880 | 0.34589445067661 | 0.799997353831495 | 0.738984553510172 | ZFP36L2/SPRY2/NPR2/NR4A1/HYAL2/ZFP36/RHOD/SOS | 15 | FALSE | FALSE |
| robust_down | BP | GO:0002706 | regulation of lymphocyte mediated immunity | 19/1829 | 102/10880 | 0.35017166076543 | 0.809163483374109 | 0.747451616701098 | STAT6/MALT1/C3/TNFRSF1B/CD55/RIF1/AZGP1/MAD2L | 19 | FALSE | FALSE |
| robust_down | BP | GO:0006865 | amino acid transport | 19/1829 | 102/10880 | 0.35017166076543 | 0.809163483374109 | 0.747451616701098 | SLC1A5/SLC7A6/SLC25A13/SLC1A1/LRRC8A/CLN8/PSEN | 19 | FALSE | FALSE |
| robust_down | BP | GO:0060760 | positive regulation of response to cytokine stimulus | 10/1829 | 51/10880 | 0.350636537055647 | 0.809874529559727 | 0.748108434058665 | AXL/RIPK1/CSF1/CREBRF/DHX9/NRDC/IL1R1/TLR4/MA | 10 | FALSE | FALSE |
| robust_down | BP | GO:0002761 | regulation of myeloid leukocyte differentiation | 16/1829 | 85/10880 | 0.351931892296487 | 0.812502258514246 | 0.750535755972795 | GATA2/KLF10/CTNNBIP1/RIPK1/CSF1/PPP3CA/RARA/M | 16 | FALSE | FALSE |

| set | ONTOLOGY | ID | Description | GeneRatio | BgRatio | pvalue | p.adjust | qvalue | geneID | Count | contains_NPPA | contains_NPPB |
|---|---|---|---|---|---|---|---|---|---|---|---|---|
| robust_down | BP | GO:0033143 | regulation of intracellular steroid hormone receptor sig | 13/1829 | 68/10880 | 0.352486874444572 | 0.813419106141012 | 0.7513826790668 | KDM1A/EP300/SIRT1/PKN1/NCOR2/CREBRF/KMT2D/DD | 13 | FALSE | FALSE |
| robust_down | BP | GO:0060412 | ventricular septum morphogenesis | 8/1829 | 40/10880 | 0.355768377910929 | 0.813436305765516 | 0.751398566940395 | HES1/TGFBR3/TBX3/TGFBR2/SMAD4/TGFBR1/HEYL/RBP | 8 | FALSE | FALSE |
| robust_down | BP | GO:1902808 | positive regulation of cell cycle G1/S phase transition | 8/1829 | 40/10880 | 0.355768377910929 | 0.813436305765516 | 0.751398566940395 | EGFR/ANXA1/STXBP4/ADAMTS1/RGCC/CCND3/CUL4B/ | 8 | FALSE | FALSE |
| robust_down | BP | GO:0044089 | positive regulation of cellular component biogenesis | 70/1829 | 398/10880 | 0.357056231727555 | 0.813436305765516 | 0.751398566940395 | CLSTN2/GPSM2/SNX30/WASF2/PALM/RACK1/EPS8/CDC | 70 | FALSE | FALSE |
| robust_down | BP | GO:0002066 | columnar/cuboidal epithelial cell development | 4/1829 | 18/10880 | 0.358478820805014 | 0.813436305765516 | 0.751398566940395 | GATA2/RARA/GPAT4/XBP1 | 4 | FALSE | FALSE |
| robust_down | BP | GO:0002082 | regulation of oxidative phosphorylation | 4/1829 | 18/10880 | 0.358478820805014 | 0.813436305765516 | 0.751398566940395 | NUPR1/TMEM135/SLC25A33/RHOA | 4 | FALSE | FALSE |
| robust_down | BP | GO:0007617 | mating behavior | 4/1829 | 18/10880 | 0.358478820805014 | 0.813436305765516 | 0.751398566940395 | ADA/SERPINA5/THRA/NCOA1 | 4 | FALSE | FALSE |
| robust_down | BP | GO:0009127 | purine nucleoside monophosphate biosynthetic process | 4/1829 | 18/10880 | 0.358478820805014 | 0.813436305765516 | 0.751398566940395 | ADA/ATIC/GMPS/IMPDH1 | 4 | FALSE | FALSE |
| robust_down | BP | GO:0034377 | plasma lipoprotein particle assembly | 4/1829 | 18/10880 | 0.358478820805014 | 0.813436305765516 | 0.751398566940395 | APOB/SOAT1/ABCA1/LPCAT3 | 4 | FALSE | FALSE |
| robust_down | BP | GO:0034698 | response to gonadotropin | 4/1829 | 18/10880 | 0.358478820805014 | 0.813436305765516 | 0.751398566940395 | TGFBR3/NPR2/ALAS1/ITGA3 | 4 | FALSE | FALSE |
| robust_down | BP | GO:0045649 | regulation of macrophage differentiation | 4/1829 | 18/10880 | 0.358478820805014 | 0.813436305765516 | 0.751398566940395 | GATA2/RIPK1/CSF1/QKI | 4 | FALSE | FALSE |
| robust_down | BP | GO:0045945 | positive regulation of transcription by RNA polymerase II | 4/1829 | 18/10880 | 0.358478820805014 | 0.813436305765516 | 0.751398566940395 | SF3B1/ICE1/BAZ1B/ELL | 4 | FALSE | FALSE |
| robust_down | BP | GO:0046337 | phosphatidylethanolamine metabolic process | 4/1829 | 18/10880 | 0.358478820805014 | 0.813436305765516 | 0.751398566940395 | ETNK2/PLA2G2A/PCYT2/LPIN1 | 4 | FALSE | FALSE |
| robust_down | BP | GO:0046835 | carbohydrate phosphorylation | 4/1829 | 18/10880 | 0.358478820805014 | 0.813436305765516 | 0.751398566940395 | GALK2/GALK1/EPM2A/POMK | 4 | FALSE | FALSE |
| robust_down | BP | GO:0046885 | regulation of hormone biosynthetic process | 4/1829 | 18/10880 | 0.358478820805014 | 0.813436305765516 | 0.751398566940395 | BMP2/EGR1/ATP1A1/NR5A2 | 4 | FALSE | FALSE |
| robust_down | BP | GO:0050891 | multicellular organismal-level water homeostasis | 4/1829 | 18/10880 | 0.358478820805014 | 0.813436305765516 | 0.751398566940395 | HYAL2/AQP3/INPP5K/HAS2 | 4 | FALSE | FALSE |
| robust_down | BP | GO:0055070 | copper ion homeostasis | 4/1829 | 18/10880 | 0.358478820805014 | 0.813436305765516 | 0.751398566940395 | ANKRD9/CUTC/SLC31A2/CP | 4 | FALSE | FALSE |
| robust_down | BP | GO:0060441 | epithelial tube branching involved in lung morphogenesi | 4/1829 | 18/10880 | 0.358478820805014 | 0.813436305765516 | 0.751398566940395 | SPRY2/CTSH/DLG5/RDH10 | 4 | FALSE | FALSE |
| robust_down | BP | GO:0097734 | extracellular exosome biogenesis | 4/1829 | 18/10880 | 0.358478820805014 | 0.813436305765516 | 0.751398566940395 | HGS/SDCBP/RAB11A/ATP9A | 4 | FALSE | FALSE |
| robust_down | BP | GO:1901071 | glucosamine-containing compound metabolic process | 4/1829 | 18/10880 | 0.358478820805014 | 0.813436305765516 | 0.751398566940395 | CHST7/GNPDA2/LARGE1/CHST3 | 4 | FALSE | FALSE |
| robust_down | BP | GO:1902254 | negative regulation of intrinsic apoptotic signaling path | 4/1829 | 18/10880 | 0.358478820805014 | 0.813436305765516 | 0.751398566940395 | ZNF385A/KDM1A/RRN3/SIRT1 | 4 | FALSE | FALSE |
| robust_down | BP | GO:0003002 | regionalization | 43/1829 | 241/10880 | 0.358644591287282 | 0.813436305765516 | 0.751398566940395 | SOX18/WDR19/PTCH1/SKI/CTNNBIP1/HES1/C3/EP300/ | 43 | FALSE | FALSE |
| robust_down | BP | GO:0045926 | negative regulation of growth | 29/1829 | 160/10880 | 0.358892853886492 | 0.813436305765516 | 0.751398566940395 | RACK1/PTCH1/PTPRS/SH3BP4/ADAM15/ING1/SOX17/E | 29 | FALSE | FALSE |
| robust_down | BP | GO:0006879 | intracellular iron ion homeostasis | 11/1829 | 57/10880 | 0.359259925066601 | 0.813436305765516 | 0.751398566940395 | SCARA5/STEAP4/NEO1/SMAD5/ABCB7/SMAD4/CISD1/S | 11 | FALSE | FALSE |
| robust_down | BP | GO:0048524 | positive regulation of viral process | 11/1829 | 57/10880 | 0.359259925066601 | 0.813436305765516 | 0.751398566940395 | AXL/TMEM39A/FURIN/FMR1/DHX9/TBC1D20/STOM/PP | 11 | FALSE | FALSE |
| robust_down | BP | GO:0060612 | adipose tissue development | 11/1829 | 57/10880 | 0.359259925066601 | 0.813436305765516 | 0.751398566940395 | EBF2/CSF1/NCOA1/SIRT1/ERRFI1/PPARG/CD2AP/XBP1/ | 11 | FALSE | FALSE |
| robust_down | BP | GO:0010934 | macrophage cytokine production | 6/1829 | 29/10880 | 0.359440028765395 | 0.813436305765516 | 0.751398566940395 | AXL/SIRT1/LITAF/TLR4/TICAM1/CD36 | 6 | FALSE | FALSE |
| robust_down | BP | GO:0010935 | regulation of macrophage cytokine production | 6/1829 | 29/10880 | 0.359440028765395 | 0.813436305765516 | 0.751398566940395 | AXL/SIRT1/LITAF/TLR4/TICAM1/CD36 | 6 | FALSE | FALSE |
| robust_down | BP | GO:0014002 | astrocyte development | 6/1829 | 29/10880 | 0.359440028765395 | 0.813436305765516 | 0.751398566940395 | EIF2B5/LDLR/PSEN1/NR1D1/NAGLU/TLR4 | 6 | FALSE | FALSE |
| robust_down | BP | GO:0019082 | viral protein processing | 6/1829 | 29/10880 | 0.359440028765395 | 0.813436305765516 | 0.751398566940395 | MGAT1/ST6GALNAC3/EDEM2/FURIN/GSK3A/MAN2A1 | 6 | FALSE | FALSE |
| robust_down | BP | GO:0030279 | negative regulation of ossification | 6/1829 | 29/10880 | 0.359440028765395 | 0.813436305765516 | 0.751398566940395 | RFLNB/SMAD3/ACVR1B/SRGN/TMEM53/RBPJ | 6 | FALSE | FALSE |
| robust_down | BP | GO:0030511 | positive regulation of transforming growth factor beta r | 6/1829 | 29/10880 | 0.359440028765395 | 0.813436305765516 | 0.751398566940395 | CREBBP/EP300/TGFBR3/SDCBP/GOT1/SMAD4 | 6 | FALSE | FALSE |
| robust_down | BP | GO:0030858 | positive regulation of epithelial cell differentiation | 6/1829 | 29/10880 | 0.359440028765395 | 0.813436305765516 | 0.751398566940395 | PTCH1/BMP2/NCOA3/ACVRL1/VEZF1/ATOH8 | 6 | FALSE | FALSE |
| robust_down | BP | GO:0031116 | positive regulation of microtubule polymerization | 6/1829 | 29/10880 | 0.359440028765395 | 0.813436305765516 | 0.751398566940395 | CDK5RAP2/AKAP9/RAC1/MECP2/MET/GIT1 | 6 | FALSE | FALSE |
| robust_down | BP | GO:0033046 | negative regulation of sister chromatid segregation | 6/1829 | 29/10880 | 0.359440028765395 | 0.813436305765516 | 0.751398566940395 | ZW10/CDK5RAP2/DUSP1/MAD2L2/IK/SPC24 | 6 | FALSE | FALSE |
| robust_down | BP | GO:0033048 | negative regulation of mitotic sister chromatid segregati | 6/1829 | 29/10880 | 0.359440028765395 | 0.813436305765516 | 0.751398566940395 | ZW10/CDK5RAP2/DUSP1/MAD2L2/IK/SPC24 | 6 | FALSE | FALSE |
| robust_down | BP | GO:0042119 | neutrophil activation | 6/1829 | 29/10880 | 0.359440028765395 | 0.813436305765516 | 0.751398566940395 | ANXA3/ANXA1/PRKCD/PLA2G2A/STXBP3/BCR | 6 | FALSE | FALSE |
| robust_down | BP | GO:0045823 | positive regulation of heart contraction | 6/1829 | 29/10880 | 0.359440028765395 | 0.813436305765516 | 0.751398566940395 | ADA/SLC1A1/ATP2A2/GSK3A/ATP1A1/RYR2 | 6 | FALSE | FALSE |
| robust_down | BP | GO:0045841 | negative regulation of mitotic metaphase/anaphase tran | 6/1829 | 29/10880 | 0.359440028765395 | 0.813436305765516 | 0.751398566940395 | ZW10/CDK5RAP2/DUSP1/MAD2L2/IK/SPC24 | 6 | FALSE | FALSE |
| robust_down | BP | GO:0046839 | phospholipid dephosphorylation | 6/1829 | 29/10880 | 0.359440028765395 | 0.813436305765516 | 0.751398566940395 | SGPP2/PLPP3/SGPP1/INPP5K/MTMR3/OCRL | 6 | FALSE | FALSE |
| robust_down | BP | GO:0060074 | synapse maturation | 6/1829 | 29/10880 | 0.359440028765395 | 0.813436305765516 | 0.751398566940395 | PALM/LNX1/SYBU/NFATC4/YWHAZ/NFIA | 6 | FALSE | FALSE |
| robust_down | BP | GO:0061081 | positive regulation of myeloid leukocyte cytokine produ | 6/1829 | 29/10880 | 0.359440028765395 | 0.813436305765516 | 0.751398566940395 | BCL10/SIRT1/TLR4/TICAM1/MAVS/CD36 | 6 | FALSE | FALSE |
| robust_down | BP | GO:1903524 | positive regulation of blood circulation | 6/1829 | 29/10880 | 0.359440028765395 | 0.813436305765516 | 0.751398566940395 | ADA/SLC1A1/ATP2A2/GSK3A/ATP1A1/RYR2 | 6 | FALSE | FALSE |
| robust_down | BP | GO:1903846 | positive regulation of cellular response to transforming | 6/1829 | 29/10880 | 0.359440028765395 | 0.813436305765516 | 0.751398566940395 | CREBBP/EP300/TGFBR3/SDCBP/GOT1/SMAD4 | 6 | FALSE | FALSE |
| robust_down | BP | GO:2000816 | negative regulation of mitotic sister chromatid separatio | 6/1829 | 29/10880 | 0.359440028765395 | 0.813436305765516 | 0.751398566940395 | ZW10/CDK5RAP2/DUSP1/MAD2L2/IK/SPC24 | 6 | FALSE | FALSE |
| robust_down | BP | GO:0070252 | actin-mediated cell contraction | 18/1829 | 97/10880 | 0.362488731127319 | 0.819615810223377 | 0.757106783749908 | GSN/JUP/SHTN1/EMP2/SCN3A/AKAP9/MYH6/ATP2A2/D | 18 | FALSE | FALSE |
| robust_down | BP | GO:0098754 | detoxification | 18/1829 | 97/10880 | 0.362488731127319 | 0.819615810223377 | 0.757106783749908 | AIFM2/FBLN5/UBIAD1/TPO/MGST1/TXNRD3/SLC22A3/N | 18 | FALSE | FALSE |
| robust_down | BP | GO:0016051 | carbohydrate biosynthetic process | 26/1829 | 143/10880 | 0.363069830883015 | 0.820569666026394 | 0.757987892545243 | IRS1/PTH1R/IRS2/EP300/ATF4/ENO1/MPDU1/CRTC2/F | 26 | FALSE | FALSE |
| robust_down | BP | GO:0006813 | potassium ion transport | 22/1829 | 120/10880 | 0.363423361206888 | 0.821008584085529 | 0.758393335968779 | SLC9A7/MCOLN1/ATF4/KCNIP2/KCNJ11/KCNJ12/CDK2/ | 22 | FALSE | FALSE |
| robust_down | BP | GO:0097530 | granulocyte migration | 15/1829 | 80/10880 | 0.365146377398786 | 0.824539562986828 | 0.761655020341025 | JAGN1/CSF1/EMP2/ANXA1/RAC1/DPP4/IL1R1/C3AR1/PT | 15 | FALSE | FALSE |
| robust_down | BP | GO:0006650 | glycerophospholipid metabolic process | 41/1829 | 230/10880 | 0.365479908410666 | 0.824887450491034 | 0.761976375768935 | SMPD4/IP6K1/PIGH/INPP1/IMPA2/PIP4K2C/MTMR14/S[illegible] | 41 | FALSE | FALSE |
| robust_down | BP | GO:0050808 | synapse organization | 70/1829 | 399/10880 | 0.36572669536795 | 0.824887450491034 | 0.761976375768935 | CLSTN2/NEGR1/WASF2/PALM/MUSK/PCDHGC3/NLGN2/ | 70 | FALSE | FALSE |
| robust_down | BP | GO:1902116 | negative regulation of organelle assembly | 9/1829 | 46/10880 | 0.366100834324276 | 0.824887450491034 | 0.761976375768935 | NUPR1/LPAR1/CDK5RAP2/SEC22B/TMEM39A/GDI2/PHF | 9 | FALSE | FALSE |
| robust_down | BP | GO:2000401 | regulation of lymphocyte migration | 9/1829 | 46/10880 | 0.366100834324276 | 0.824887450491034 | 0.761976375768935 | APOD/ABL2/MIA3/IL27RA/SPNS2/CCL2/SELENOK/RHO | 9 | FALSE | FALSE |
| robust_down | BP | GO:2000785 | regulation of autophagosome assembly | 9/1829 | 46/10880 | 0.366100834324276 | 0.824887450491034 | 0.761976375768935 | SNX30/NUPR1/TBC1D12/SEC22B/PIP4K2C/ULK1/TMEM | 9 | FALSE | FALSE |
| robust_down | BP | GO:0072330 | monocarboxylic acid biosynthetic process | 27/1829 | 149/10880 | 0.366384951031732 | 0.82493432037363 | 0.762019671061222 | ACSM3/HSD17B4/ACACB/ACSL1/ACSS1/PRKAB1/ACADV | 27 | FALSE | FALSE |
| robust_down | BP | GO:0021954 | central nervous system neuron development | 12/1829 | 63/10880 | 0.366761988739761 | 0.82493432037363 | 0.762019671061222 | GATA2/LHX6/SZT2/ZMIZ1/TSKU/RAC1/NR4A2/SECISBP | 12 | FALSE | FALSE |
| robust_down | BP | GO:0032612 | interleukin-1 production | 12/1829 | 63/10880 | 0.366761988739761 | 0.82493432037363 | 0.762019671061222 | RELA/MALT1/ELF4/ANXA1/EGR1/ZC3H12A/SMAD3/ERR[illegible] | 12 | FALSE | FALSE |
| robust_down | BP | GO:0032652 | regulation of interleukin-1 production | 12/1829 | 63/10880 | 0.366761988739761 | 0.82493432037363 | 0.762019671061222 | RELA/MALT1/ELF4/ANXA1/EGR1/ZC3H12A/SMAD3/ERR[illegible] | 12 | FALSE | FALSE |
| robust_down | BP | GO:0042326 | negative regulation of phosphorylation | 19/1829 | 103/10880 | 0.367146794247372 | 0.824975003618612 | 0.762057251547563 | GPRC5A/PTPN13/ANKLE2/NPM1/DEPTOR/DUSP1/ZFYVE | 19 | FALSE | FALSE |
| robust_down | BP | GO:1904950 | negative regulation of establishment of protein localizat | 19/1829 | 103/10880 | 0.367146794247372 | 0.824975003618612 | 0.762057251547563 | SREBF1/IRS1/PIM3/CORO2B/JAGN1/NEO1/APOD/FOXO[illegible] | 19 | FALSE | FALSE |
| robust_down | BP | GO:0003012 | muscle system process | 60/1829 | 341/10880 | 0.369298186366133 | 0.824975003618612 | 0.762057251547563 | GSN/KLF4/JUP/ACACB/ADA/PDGFRB/TNFRSF1B/ENO1/ | 60 | FALSE | FALSE |

| set | ONTOLOGY | ID | Description | GeneRatio | BgRatio | pvalue | p.adjust | qvalue | geneID | Count | contains_NPPA | contains_NPPB |
|---|---|---|---|---|---|---|---|---|---|---|---|---|
| robust_down | BP | GO:0031348 | negative regulation of defense response | 33/1829 | 184/10880 | 0.370369786638778 | 0.824975003618612 | 0.762057251547563 | SERPING1/KLF4/MCOLN1/TEK/ADA/TNFRSF1B/ELF4/PR | 33 | FALSE | FALSE |
| robust_down | BP | GO:0097191 | extrinsic apoptotic signaling pathway | 33/1829 | 184/10880 | 0.370369786638778 | 0.824975003618612 | 0.762057251547563 | LTBR/KLF4/RELA/ICAM1/RIPK1/TNFRSF1B/MKNK2/DEP | 33 | FALSE | FALSE |
| robust_down | BP | GO:0032368 | regulation of lipid transport | 16/1829 | 86/10880 | 0.370575074755205 | 0.824975003618612 | 0.762057251547563 | PTCH1/IRS2/PLTP/RXRA/ACSL1/AGTR1/ANXA2/SIRT1/F | 16 | FALSE | FALSE |
| robust_down | BP | GO:0032635 | interleukin-6 production | 16/1829 | 86/10880 | 0.370575074755205 | 0.824975003618612 | 0.762057251547563 | RELA/ELF4/BCL10/ZC3H12A/HYAL2/DHX9/ARRB2/CEBPE | 16 | FALSE | FALSE |
| robust_down | BP | GO:0032675 | regulation of interleukin-6 production | 16/1829 | 86/10880 | 0.370575074755205 | 0.824975003618612 | 0.762057251547563 | RELA/ELF4/BCL10/ZC3H12A/HYAL2/DHX9/ARRB2/CEBPE | 16 | FALSE | FALSE |
| robust_down | BP | GO:0048593 | camera-type eye morphogenesis | 16/1829 | 86/10880 | 0.370575074755205 | 0.824975003618612 | 0.762057251547563 | SKI/ATF4/TSKU/TOPORS/EPHA2/SLC1A1/IFT122/NECT | 16 | FALSE | FALSE |
| robust_down | BP | GO:0007249 | canonical NF-kappaB signal transduction | 49/1829 | 277/10880 | 0.370649867070202 | 0.824975003618612 | 0.762057251547563 | LTBR/KLF4/RELA/MALT1/CREBBP/BIRC2/LPAR1/EP300/ | 49 | FALSE | FALSE |
| robust_down | BP | GO:0006261 | DNA-templated DNA replication | 24/1829 | 132/10880 | 0.370898898063714 | 0.824975003618612 | 0.762057251547563 | WRN/RBBP8/POLE/POLA1/MCMBP/CDK2/CHRAC1/PRIM | 24 | FALSE | FALSE |
| robust_down | BP | GO:0045861 | negative regulation of proteolysis | 20/1829 | 109/10880 | 0.371462649696429 | 0.824975003618612 | 0.762057251547563 | GAS1/TIMP3/CST3/UBXN1/RPL5/SERPINB8/BAG6/FURIN | 20 | FALSE | FALSE |
| robust_down | BP | GO:0002886 | regulation of myeloid leukocyte mediated immunity | 7/1829 | 35/10880 | 0.372686871060363 | 0.824975003618612 | 0.762057251547563 | GATA2/C3/PDPK1/VAMP8/BCR/TICAM1/MAVS | 7 | FALSE | FALSE |
| robust_down | BP | GO:0006497 | protein lipidation | 7/1829 | 35/10880 | 0.372686871060363 | 0.824975003618612 | 0.762057251547563 | NMT2/GLUL/PORCN/ZDHHC20/ZDHHC2/SELENOK/ZDHH | 7 | FALSE | FALSE |
| robust_down | BP | GO:0010662 | regulation of striated muscle cell apoptotic process | 7/1829 | 35/10880 | 0.372686871060363 | 0.824975003618612 | 0.762057251547563 | NUPR1/NACA/ATP2A2/MAP3K5/PDPK1/SMAD4/BNIP3 | 7 | FALSE | FALSE |
| robust_down | BP | GO:0060042 | retina morphogenesis in camera-type eye | 7/1829 | 35/10880 | 0.372686871060363 | 0.824975003618612 | 0.762057251547563 | TOPORS/SLC1A1/NAGLU/LARGE1/NECTIN3/MAN2A1/ZH | 7 | FALSE | FALSE |
| robust_down | BP | GO:0099622 | cardiac muscle cell membrane repolarization | 7/1829 | 35/10880 | 0.372686871060363 | 0.824975003618612 | 0.762057251547563 | KCNIP2/AKAP9/YWHAE/KCNJ8/ATP1A1/FLNA/KCND3 | 7 | FALSE | FALSE |
| robust_down | BP | GO:1900101 | regulation of endoplasmic reticulum unfolded protein r | 7/1829 | 35/10880 | 0.372686871060363 | 0.824975003618612 | 0.762057251547563 | RACK1/CREBRF/AKT3/NCK1/NCK2/XBP1/ATAD3A | 7 | FALSE | FALSE |
| robust_down | BP | GO:1902686 | mitochondrial outer membrane permeabilization involve | 7/1829 | 35/10880 | 0.372686871060363 | 0.824975003618612 | 0.762057251547563 | SLC25A4/BNIP3L/GSK3A/RHOT1/ACAA2/BNIP3/VDAC2 | 7 | FALSE | FALSE |
| robust_down | BP | GO:1904646 | cellular response to amyloid-beta | 7/1829 | 35/10880 | 0.372686871060363 | 0.824975003618612 | 0.762057251547563 | APOB/ICAM1/VCAM1/PSEN1/FOXO3/TLR4/CD36 | 7 | FALSE | FALSE |
| robust_down | BP | GO:0033559 | unsaturated fatty acid metabolic process | 13/1829 | 69/10880 | 0.373373937245554 | 0.824975003618612 | 0.762057251547563 | AKR1C1/HSD17B4/DAGLA/ACSL1/TMEM135/SIRT1/SCD/ | 13 | FALSE | FALSE |
| robust_down | BP | GO:0002764 | immune response-regulating signaling pathway | 70/1829 | 400/10880 | 0.374450674910942 | 0.824975003618612 | 0.762057251547563 | PEPD/RELA/MALT1/LILRB5/C3/PTPRS/CREBBP/BIRC2/C | 70 | FALSE | FALSE |
| robust_down | BP | GO:0008631 | intrinsic apoptotic signaling pathway in response to oxid | 10/1829 | 52/10880 | 0.374781521517709 | 0.824975003618612 | 0.762057251547563 | MMP2/RACK1/ATF4/STK24/PRKCD/SIRT1/NONO/DAXX/ | 10 | FALSE | FALSE |
| robust_down | BP | GO:0045669 | positive regulation of osteoblast differentiation | 10/1829 | 52/10880 | 0.374781521517709 | 0.824975003618612 | 0.762057251547563 | JUND/CTNNBIP1/BMP2/PPP3CA/SMAD5/ZHX3/FAM20C | 10 | FALSE | FALSE |
| robust_down | BP | GO:1990874 | vascular associated smooth muscle cell proliferation | 10/1829 | 52/10880 | 0.374781521517709 | 0.824975003618612 | 0.762057251547563 | MMP2/FOXJ2/NDRG2/MAP3K5/PPARG/GNA12/ADAMTS | 10 | FALSE | FALSE |
| robust_down | BP | GO:0030038 | contractile actin filament bundle assembly | 17/1829 | 92/10880 | 0.37552675046615 | 0.824975003618612 | 0.762057251547563 | WASF2/CORO2B/LPAR1/ARHGAP6/SORBS3/RAC1/SMAD | 17 | FALSE | FALSE |
| robust_down | BP | GO:0043149 | stress fiber assembly | 17/1829 | 92/10880 | 0.37552675046615 | 0.824975003618612 | 0.762057251547563 | WASF2/CORO2B/LPAR1/ARHGAP6/SORBS3/RAC1/SMAD | 17 | FALSE | FALSE |
| robust_down | BP | GO:0055123 | digestive system development | 17/1829 | 92/10880 | 0.37552675046615 | 0.824975003618612 | 0.762057251547563 | EGFR/WDR19/HES1/ADA/LGR4/SOX17/PDGFRA/SMAD3 | 17 | FALSE | FALSE |
| robust_down | BP | GO:0061157 | mRNA destabilization | 17/1829 | 92/10880 | 0.37552675046615 | 0.824975003618612 | 0.762057251547563 | ZFP36L2/TNKS1BP1/DIS3L2/CNOT10/YTHDF1/SAMD4B/ | 17 | FALSE | FALSE |
| robust_down | BP | GO:0050767 | regulation of neurogenesis | 46/1829 | 260/10880 | 0.375689454119797 | 0.824975003618612 | 0.762057251547563 | GATA2/NEGR1/RELA/KDM1A/SKI/PLXNB1/HES1/PTPRS | 46 | FALSE | FALSE |
| robust_down | BP | GO:0072594 | establishment of protein localization to organelle | 71/1829 | 406/10880 | 0.375754062324493 | 0.824975003618612 | 0.762057251547563 | SREBF1/MAN1A1/SEC63/JUP/MTCH1/EP300/POM121/I[illegible] | 71 | FALSE | FALSE |
| robust_down | BP | GO:0051051 | negative regulation of transport | 52/1829 | 295/10880 | 0.375934813225822 | 0.824975003618612 | 0.762057251547563 | PID1/SREBF1/IRS1/RACK1/IRS2/PIM3/HES1/ATF4/JA | 52 | FALSE | FALSE |
| robust_down | BP | GO:0048667 | cell morphogenesis involved in neuron differentiation | 72/1829 | 412/10880 | 0.37703377117521 | 0.824975003618612 | 0.762057251547563 | UST/DCLK1/PTCH1/CYFIP1/PLXNB1/MYO7A/SSNA1/HES | 72 | FALSE | FALSE |
| robust_down | BP | GO:0000097 | sulfur amino acid biosynthetic process | 3/1829 | 13/10880 | 0.377468288769346 | 0.824975003618612 | 0.762057251547563 | MTHFR/MTHFD1/CTH | 3 | FALSE | FALSE |
| robust_down | BP | GO:0000244 | spliceosomal tri-snRNP complex assembly | 3/1829 | 13/10880 | 0.377468288769346 | 0.824975003618612 | 0.762057251547563 | PRPF8/TSSC4/AAR2 | 3 | FALSE | FALSE |
| robust_down | BP | GO:0001767 | establishment of lymphocyte polarity | 3/1829 | 13/10880 | 0.377468288769346 | 0.824975003618612 | 0.762057251547563 | GSN/ABL2/FLOT2 | 3 | FALSE | FALSE |
| robust_down | BP | GO:0003222 | ventricular trabecula myocardium morphogenesis | 3/1829 | 13/10880 | 0.377468288769346 | 0.824975003618612 | 0.762057251547563 | ENG/TGFBR1/RBPJ | 3 | FALSE | FALSE |
| robust_down | BP | GO:0006054 | N-acetylneuraminate metabolic process | 3/1829 | 13/10880 | 0.377468288769346 | 0.824975003618612 | 0.762057251547563 | GNPDA2/NANS/CMAS | 3 | FALSE | FALSE |
| robust_down | BP | GO:0006361 | transcription initiation at RNA polymerase I promoter | 3/1829 | 13/10880 | 0.377468288769346 | 0.824975003618612 | 0.762057251547563 | RRN3/TAF1B/BAZ2A | 3 | FALSE | FALSE |
| robust_down | BP | GO:0006450 | regulation of translational fidelity | 3/1829 | 13/10880 | 0.377468288769346 | 0.824975003618612 | 0.762057251547563 | RPS5/YRDC/GATC | 3 | FALSE | FALSE |
| robust_down | BP | GO:0006541 | glutamine metabolic process | 3/1829 | 13/10880 | 0.377468288769346 | 0.824975003618612 | 0.762057251547563 | GLUL/MECP2/GLUD1 | 3 | FALSE | FALSE |
| robust_down | BP | GO:0007076 | mitotic chromosome condensation | 3/1829 | 13/10880 | 0.377468288769346 | 0.824975003618612 | 0.762057251547563 | AKAP8/BAZ1B/NCAPD3 | 3 | FALSE | FALSE |
| robust_down | BP | GO:0009065 | glutamine family amino acid catabolic process | 3/1829 | 13/10880 | 0.377468288769346 | 0.824975003618612 | 0.762057251547563 | GLUL/GLUD1/GOT1 | 3 | FALSE | FALSE |
| robust_down | BP | GO:0010842 | retina layer formation | 3/1829 | 13/10880 | 0.377468288769346 | 0.824975003618612 | 0.762057251547563 | TOPORS/SLC1A1/LARGE1 | 3 | FALSE | FALSE |
| robust_down | BP | GO:0015867 | ATP transport | 3/1829 | 13/10880 | 0.377468288769346 | 0.824975003618612 | 0.762057251547563 | CALHM2/SLC25A4/SLC25A24 | 3 | FALSE | FALSE |
| robust_down | BP | GO:0040020 | regulation of meiotic nuclear division | 3/1829 | 13/10880 | 0.377468288769346 | 0.824975003618612 | 0.762057251547563 | RAD1/MSX1/NPR2 | 3 | FALSE | FALSE |
| robust_down | BP | GO:0045176 | apical protein localization | 3/1829 | 13/10880 | 0.377468288769346 | 0.824975003618612 | 0.762057251547563 | NAPA/DLG5/ACTB | 3 | FALSE | FALSE |
| robust_down | BP | GO:0045346 | regulation of MHC class II biosynthetic process | 3/1829 | 13/10880 | 0.377468288769346 | 0.824975003618612 | 0.762057251547563 | SIRT1/XBP1/TLR4 | 3 | FALSE | FALSE |
| robust_down | BP | GO:0045475 | locomotor rhythm | 3/1829 | 13/10880 | 0.377468288769346 | 0.824975003618612 | 0.762057251547563 | EGR1/USP2/NAGLU | 3 | FALSE | FALSE |
| robust_down | BP | GO:0046049 | UMP metabolic process | 3/1829 | 13/10880 | 0.377468288769346 | 0.824975003618612 | 0.762057251547563 | DPYD/CMPK1/UCK1 | 3 | FALSE | FALSE |
| robust_down | BP | GO:0050884 | neuromuscular process controlling posture | 3/1829 | 13/10880 | 0.377468288769346 | 0.824975003618612 | 0.762057251547563 | MECP2/CLN8/LARGE1 | 3 | FALSE | FALSE |
| robust_down | BP | GO:0060602 | branch elongation of an epithelium | 3/1829 | 13/10880 | 0.377468288769346 | 0.824975003618612 | 0.762057251547563 | SPRY2/AREG/RDH10 | 3 | FALSE | FALSE |
| robust_down | BP | GO:0060706 | cell differentiation involved in embryonic placenta dev | 3/1829 | 13/10880 | 0.377468288769346 | 0.824975003618612 | 0.762057251547563 | SNAI1/KRT8/E2F8 | 3 | FALSE | FALSE |
| robust_down | BP | GO:0060816 | random inactivation of X chromosome | 3/1829 | 13/10880 | 0.377468288769346 | 0.824975003618612 | 0.762057251547563 | HNRNPK/HNRNPU/SPEN | 3 | FALSE | FALSE |
| robust_down | BP | GO:0061635 | regulation of protein complex stability | 3/1829 | 13/10880 | 0.377468288769346 | 0.824975003618612 | 0.762057251547563 | TBX3/NCLN/PCM1 | 3 | FALSE | FALSE |
| robust_down | BP | GO:0090030 | regulation of steroid hormone biosynthetic process | 3/1829 | 13/10880 | 0.377468288769346 | 0.824975003618612 | 0.762057251547563 | BMP2/ATP1A1/NR5A2 | 3 | FALSE | FALSE |
| robust_down | BP | GO:0097396 | response to interleukin-17 | 3/1829 | 13/10880 | 0.377468288769346 | 0.824975003618612 | 0.762057251547563 | NFKBIZ/USP25/SOCS3 | 3 | FALSE | FALSE |
| robust_down | BP | GO:0097398 | cellular response to interleukin-17 | 3/1829 | 13/10880 | 0.377468288769346 | 0.824975003618612 | 0.762057251547563 | NFKBIZ/USP25/SOCS3 | 3 | FALSE | FALSE |
| robust_down | BP | GO:1902065 | response to L-glutamate | 3/1829 | 13/10880 | 0.377468288769346 | 0.824975003618612 | 0.762057251547563 | BAIAP2/ABCB1/KCNB1 | 3 | FALSE | FALSE |
| robust_down | BP | GO:1903358 | regulation of Golgi organization | 3/1829 | 13/10880 | 0.377468288769346 | 0.824975003618612 | 0.762057251547563 | STX5/RBSN/AKAP9 | 3 | FALSE | FALSE |
| robust_down | BP | GO:2000272 | negative regulation of signaling receptor activity | 3/1829 | 13/10880 | 0.377468288769346 | 0.824975003618612 | 0.762057251547563 | GPRC5A/ZFYVE28/ERRFI1 | 3 | FALSE | FALSE |
| robust_down | BP | GO:0008207 | C21-steroid hormone metabolic process | 5/1829 | 24/10880 | 0.377986800610041 | 0.824975003618612 | 0.762057251547563 | AKR1C1/CACNA1H/BMP2/EGR1/AKR1C3 | 5 | FALSE | FALSE |
| robust_down | BP | GO:0008299 | isoprenoid biosynthetic process | 5/1829 | 24/10880 | 0.377986800610041 | 0.824975003618612 | 0.762057251547563 | LSS/PDSS2/RDH10/AKR1C3/ALDH1A3 | 5 | FALSE | FALSE |
| robust_down | BP | GO:0022011 | myelination in peripheral nervous system | 5/1829 | 24/10880 | 0.377986800610041 | 0.824975003618612 | 0.762057251547563 | SKI/ITGB4/PLEC/PARD3/PRX | 5 | FALSE | FALSE |
| robust_down | BP | GO:0032292 | peripheral nervous system axon ensheathment | 5/1829 | 24/10880 | 0.377986800610041 | 0.824975003618612 | 0.762057251547563 | SKI/ITGB4/PLEC/PARD3/PRX | 5 | FALSE | FALSE |

| set | ONTOLOGY | ID | Description | GeneRatio | BgRatio | pvalue | p.adjust | qvalue | geneID | Count | contains_NPPA | contains_NPPB |
|---|---|---|---|---|---|---|---|---|---|---|---|---|
| robust_down | BP | GO:0043406 | positive regulation of MAP kinase activity | 5/1829 | 24/10880 | 0.377986800610041 | 0.824975003618612 | 0.762057251547563 | SASH1/PDGFRB/MAP3K4/PDGFB/FLT1 | 5 | FALSE | FALSE |
| robust_down | BP | GO:0060055 | angiogenesis involved in wound healing | 5/1829 | 24/10880 | 0.377986800610041 | 0.824975003618612 | 0.762057251547563 | GATA2/GPR4/NPR2/XBP1/PIK3CB | 5 | FALSE | FALSE |
| robust_down | BP | GO:0060122 | inner ear receptor cell stereocilium organization | 5/1829 | 24/10880 | 0.377986800610041 | 0.824975003618612 | 0.762057251547563 | MYO7A/HES1/CECR2/TSKU/TRIOBP | 5 | FALSE | FALSE |
| robust_down | BP | GO:0071354 | cellular response to interleukin-6 | 5/1829 | 24/10880 | 0.377986800610041 | 0.824975003618612 | 0.762057251547563 | PID1/RELA/RIPK1/SMAD4/SOCS3 | 5 | FALSE | FALSE |
| robust_down | BP | GO:0098868 | bone growth | 5/1829 | 24/10880 | 0.377986800610041 | 0.824975003618612 | 0.762057251547563 | FBLN5/RARA/TSKU/TGFBR2/NPR2 | 5 | FALSE | FALSE |
| robust_down | BP | GO:0046467 | membrane lipid biosynthetic process | 22/1829 | 121/10880 | 0.379228609063755 | 0.826015556101718 | 0.763018444992078 | SMPD4/PIGH/ST6GALNAC3/CERS2/FUT1/ACER3/B4GALT | 22 | FALSE | FALSE |
| robust_down | BP | GO:0002367 | cytokine production involved in immune response | 14/1829 | 75/10880 | 0.379265050599003 | 0.826015556101718 | 0.763018444992078 | AXL/MALT1/TNFRSF1B/CD55/BCL10/SIRT1/LITAF/IL1R1 | 14 | FALSE | FALSE |
| robust_down | BP | GO:0002718 | regulation of cytokine production involved in immune r | 14/1829 | 75/10880 | 0.379265050599003 | 0.826015556101718 | 0.763018444992078 | AXL/MALT1/TNFRSF1B/CD55/BCL10/SIRT1/LITAF/IL1R1 | 14 | FALSE | FALSE |
| robust_down | BP | GO:0014812 | muscle cell migration | 14/1829 | 75/10880 | 0.379265050599003 | 0.826015556101718 | 0.763018444992078 | LPAR1/FOXO4/PDGFRB/ANXA1/TCP11L2/GNA12/ADAMT | 14 | FALSE | FALSE |
| robust_down | BP | GO:0033045 | regulation of sister chromatid segregation | 14/1829 | 75/10880 | 0.379265050599003 | 0.826015556101718 | 0.763018444992078 | ZW10/CDK5RAP2/DUSP1/ANAPC5/SIRT1/ACTB/MAD2L2 | 14 | FALSE | FALSE |
| robust_down | BP | GO:0120035 | regulation of plasma membrane bounded cell projection | 83/1829 | 477/10880 | 0.381649830241373 | 0.830016607392163 | 0.766714351093867 | PMP22/UST/KLF4/NEGR1/WASF2/PALM/KDM1A/EPS8/C | 83 | FALSE | FALSE |
| robust_down | BP | GO:0009308 | amine metabolic process | 11/1829 | 58/10880 | 0.38222045314483 | 0.830016607392163 | 0.766714351093867 | CHDH/VCAM1/EPAS1/PDE1B/SLC1A1/MECP2/SLC22A3 | 11 | FALSE | FALSE |
| robust_down | BP | GO:0009581 | detection of external stimulus | 11/1829 | 58/10880 | 0.38222045314483 | 0.830016607392163 | 0.766714351093867 | NMT2/JUP/TMEM87A/CEP250/GNAQ/PKD2/RGS9BP/GN | 11 | FALSE | FALSE |
| robust_down | BP | GO:0016925 | protein sumoylation | 11/1829 | 58/10880 | 0.38222045314483 | 0.830016607392163 | 0.766714351093867 | RELA/ZMIZ1/TOPORS/EGR1/SENP1/NSMCE2/UBA2/ZMI | 11 | FALSE | FALSE |
| robust_down | BP | GO:0051057 | positive regulation of small GTPase mediated signal tran | 11/1829 | 58/10880 | 0.38222045314483 | 0.830016607392163 | 0.766714351093867 | PLXNB1/LPAR1/TEK/CSF1/GPR4/RAC1/NGF/SOS1/MCF2 | 11 | FALSE | FALSE |
| robust_down | BP | GO:1902373 | negative regulation of mRNA catabolic process | 11/1829 | 58/10880 | 0.38222045314483 | 0.830016607392163 | 0.766714351093867 | ZFP36/SECISBP2/DHX9/HNRNPU/NRDE2/LARP1B/ZC3H1 | 11 | FALSE | FALSE |
| robust_down | BP | GO:0009260 | ribonucleotide biosynthetic process | 23/1829 | 127/10880 | 0.382743288293534 | 0.830016607392163 | 0.766714351093867 | PID1/ADA/RFK/ENO1/MT-ND1/ATIC/SLC25A13/MT-ND | 23 | FALSE | FALSE |
| robust_down | BP | GO:0006636 | unsaturated fatty acid biosynthetic process | 8/1829 | 41/10880 | 0.383196101103426 | 0.830016607392163 | 0.766714351093867 | HSD17B4/TMEM135/SIRT1/SCD/AKR1C3/ACOX1/DEGS1 | 8 | FALSE | FALSE |
| robust_down | BP | GO:0006826 | iron ion transport | 8/1829 | 41/10880 | 0.383196101103426 | 0.830016607392163 | 0.766714351093867 | SCARA5/MCOLN1/STEAP4/NECTIN1/ABCB7/STEAP3/SLC | 8 | FALSE | FALSE |
| robust_down | BP | GO:0043627 | response to estrogen | 8/1829 | 41/10880 | 0.383196101103426 | 0.830016607392163 | 0.766714351093867 | MMP2/SP1/EP300/RARA/RBBP5/MMP14/KMT2D/SERPI | 8 | FALSE | FALSE |
| robust_down | BP | GO:0045665 | negative regulation of neuron differentiation | 8/1829 | 41/10880 | 0.383196101103426 | 0.830016607392163 | 0.766714351093867 | HES1/PBX1/PTBP1/CDK5RAP2/FOXO3/EIF2AK4/SPAG9/ | 8 | FALSE | FALSE |
| robust_down | BP | GO:0071300 | cellular response to retinoic acid | 8/1829 | 41/10880 | 0.383196101103426 | 0.830016607392163 | 0.766714351093867 | KLF4/SERPINF1/RARA/ABL2/OSR1/ABCA1/YES1/TEAD2 | 8 | FALSE | FALSE |
| robust_down | BP | GO:1901570 | fatty acid derivative biosynthetic process | 8/1829 | 41/10880 | 0.383196101103426 | 0.830016607392163 | 0.766714351093867 | HSD17B4/ACSL1/TMEM135/FASN/GGT5/ACSS3/ACOX1/ | 8 | FALSE | FALSE |
| robust_down | BP | GO:0010506 | regulation of autophagy | 57/1829 | 325/10880 | 0.383896912974015 | 0.831185206955924 | 0.76779382594803 | DCN/SREBF1/SNX30/NUPR1/TOM1/ATP6V0A1/SH3BP4/ | 57 | FALSE | FALSE |
| robust_down | BP | GO:0003206 | cardiac chamber morphogenesis | 19/1829 | 104/10880 | 0.384261947170051 | 0.83162612925967 | 0.768201120759952 | HES1/TEK/TGFBR3/BMP2/RARA/TBX3/TGFBR2/MYH6/E | 19 | FALSE | FALSE |
| robust_down | BP | GO:0001676 | long-chain fatty acid metabolic process | 12/1829 | 64/10880 | 0.388697484555368 | 0.839183084745028 | 0.775181735568859 | HSD17B4/SLC27A4/DAGLA/ACSL1/TMEM135/GSTM4/CF | 12 | FALSE | FALSE |
| robust_down | BP | GO:0030239 | myofibril assembly | 12/1829 | 64/10880 | 0.388697484555368 | 0.839183084745028 | 0.775181735568859 | PDGFRB/PDGFRA/TMOD3/CSRP2/MYH6/PLEC/TMOD1/S | 12 | FALSE | FALSE |
| robust_down | BP | GO:0042157 | lipoprotein metabolic process | 12/1829 | 64/10880 | 0.388697484555368 | 0.839183084745028 | 0.775181735568859 | NMT2/APOB/APOD/GLUL/PORCN/LDLR/ABCA1/ZDHHC2 | 12 | FALSE | FALSE |
| robust_down | BP | GO:0051893 | regulation of focal adhesion assembly | 12/1829 | 64/10880 | 0.388697484555368 | 0.839183084745028 | 0.775181735568859 | TEK/ARHGAP6/APOD/RAC1/ACVRL1/SMAD3/MMP14/R | 12 | FALSE | FALSE |
| robust_down | BP | GO:0090109 | regulation of cell-substrate junction assembly | 12/1829 | 64/10880 | 0.388697484555368 | 0.839183084745028 | 0.775181735568859 | TEK/ARHGAP6/APOD/RAC1/ACVRL1/SMAD3/MMP14/R | 12 | FALSE | FALSE |
| robust_down | BP | GO:0007369 | gastrulation | 25/1829 | 139/10880 | 0.389162350001755 | 0.839183084745028 | 0.775181735568859 | KLF4/MMP2/RACK1/EP300/SOX17/SNAI1/DVL1/DUSP1 | 25 | FALSE | FALSE |
| robust_down | BP | GO:0007265 | Ras protein signal transduction | 16/1829 | 87/10880 | 0.389364021487361 | 0.839183084745028 | 0.775181735568859 | RGL3/SPRY2/RASGEF1B/CSF1/SHTN1/SYDE2/CDK2/NGF | 16 | FALSE | FALSE |
| robust_down | BP | GO:0030534 | adult behavior | 16/1829 | 87/10880 | 0.389364021487361 | 0.839183084745028 | 0.775181735568859 | EPS8/NLGN2/OXR1/NPC1/SLC1A1/MECP2/NTAN1/NR4 | 16 | FALSE | FALSE |
| robust_down | BP | GO:0034614 | cellular response to reactive oxygen species | 21/1829 | 116/10880 | 0.391762647163212 | 0.839183084745028 | 0.775181735568859 | KLF4/MMP2/RELA/RACK1/FBLN5/RIPK1/PDGFRA/ERCC6 | 21 | FALSE | FALSE |
| robust_down | BP | GO:0003407 | neural retina development | 9/1829 | 47/10880 | 0.391818696660751 | 0.839183084745028 | 0.775181735568859 | HES1/TOPORS/FOS/SLC1A1/PSEN1/NAGLU/TGIF1/LARG | 9 | FALSE | FALSE |
| robust_down | BP | GO:0042490 | mechanoreceptor differentiation | 9/1829 | 47/10880 | 0.391818696660751 | 0.839183084745028 | 0.775181735568859 | MYO7A/HES1/CECR2/TSKU/SLC4A7/RAC1/NAGLU/TRIOB | 9 | FALSE | FALSE |
| robust_down | BP | GO:0001774 | microglial cell activation | 6/1829 | 30/10880 | 0.391825053735016 | 0.839183084745028 | 0.775181735568859 | CALHM2/LDLR/NR1D1/NAGLU/CTSC/KCNJ8 | 6 | FALSE | FALSE |
| robust_down | BP | GO:0002639 | positive regulation of immunoglobulin production | 6/1829 | 30/10880 | 0.391825053735016 | 0.839183084745028 | 0.775181735568859 | STAT6/RIF1/MAD2L2/EXOSC6/XBP1/TP53BP1 | 6 | FALSE | FALSE |
| robust_down | BP | GO:0032467 | positive regulation of cytokinesis | 6/1829 | 30/10880 | 0.391825053735016 | 0.839183084745028 | 0.775181735568859 | PKP4/RAB11A/CSPP1/PRKCE/CHMP3/RHOA | 6 | FALSE | FALSE |
| robust_down | BP | GO:0042491 | inner ear auditory receptor cell differentiation | 6/1829 | 30/10880 | 0.391825053735016 | 0.839183084745028 | 0.775181735568859 | MYO7A/HES1/SLC4A7/RAC1/TRIOBP/RBPJ | 6 | FALSE | FALSE |
| robust_down | BP | GO:0042743 | hydrogen peroxide metabolic process | 6/1829 | 30/10880 | 0.391825053735016 | 0.839183084745028 | 0.775181735568859 | TPO/RAC1/PRDX6/CAT/CYBB/ACOX1 | 6 | FALSE | FALSE |
| robust_down | BP | GO:0043368 | positive T cell selection | 6/1829 | 30/10880 | 0.391825053735016 | 0.839183084745028 | 0.775181735568859 | BRD2/STAT6/EP300/NFATC3/BRD4/SOCS3 | 6 | FALSE | FALSE |
| robust_down | BP | GO:0044319 | wound healing, spreading of cells | 6/1829 | 30/10880 | 0.391825053735016 | 0.839183084745028 | 0.775181735568859 | ACVRL1/FLNA/RREB1/RHOA/ITGA5/ADAM17 | 6 | FALSE | FALSE |
| robust_down | BP | GO:0048536 | spleen development | 6/1829 | 30/10880 | 0.391825053735016 | 0.839183084745028 | 0.775181735568859 | PBX1/NFKBIZ/BCL3/PKN1/ADAM17/FAM210B | 6 | FALSE | FALSE |
| robust_down | BP | GO:0050805 | negative regulation of synaptic transmission | 6/1829 | 30/10880 | 0.391825053735016 | 0.839183084745028 | 0.775181735568859 | FMR1/VPS13A/ADNP/CBLN1/KCNB1/CD38 | 6 | FALSE | FALSE |
| robust_down | BP | GO:0051654 | establishment of mitochondrion localization | 6/1829 | 30/10880 | 0.391825053735016 | 0.839183084745028 | 0.775181735568859 | SYBU/RHOT1/NECTIN2/PKD1/MARK1/LRPPRC | 6 | FALSE | FALSE |
| robust_down | BP | GO:0090505 | epiboly involved in wound healing | 6/1829 | 30/10880 | 0.391825053735016 | 0.839183084745028 | 0.775181735568859 | ACVRL1/FLNA/RREB1/RHOA/ITGA5/ADAM17 | 6 | FALSE | FALSE |
| robust_down | BP | GO:1902100 | negative regulation of metaphase/anaphase transition o | 6/1829 | 30/10880 | 0.391825053735016 | 0.839183084745028 | 0.775181735568859 | ZW10/CDK5RAP2/DUSP1/MAD2L2/IK/SPC24 | 6 | FALSE | FALSE |
| robust_down | BP | GO:1903351 | cellular response to dopamine | 6/1829 | 30/10880 | 0.391825053735016 | 0.839183084745028 | 0.775181735568859 | PALM/SLC1A1/GNA11/GSK3A/ARRB2/FLNA | 6 | FALSE | FALSE |
| robust_down | BP | GO:1905819 | negative regulation of chromosome separation | 6/1829 | 30/10880 | 0.391825053735016 | 0.839183084745028 | 0.775181735568859 | ZW10/CDK5RAP2/DUSP1/MAD2L2/IK/SPC24 | 6 | FALSE | FALSE |
| robust_down | BP | GO:0014706 | striated muscle tissue development | 56/1829 | 320/10880 | 0.392233696576321 | 0.839709280622261 | 0.775667800458366 | NUPR1/SKI/MAML1/EP300/NACA/PDGFRB/TGFBR3/PDC | 56 | FALSE | FALSE |
| robust_down | BP | GO:0090407 | organophosphate biosynthetic process | 86/1829 | 496/10880 | 0.392845014088355 | 0.840668753155023 | 0.776554097616517 | PID1/PTH1R/COASY/IP6K1/PIGH/ACACB/ADA/INPP1/R | 86 | FALSE | FALSE |
| robust_down | BP | GO:0071230 | cellular response to amino acid stimulus | 13/1829 | 70/10880 | 0.394411087456017 | 0.843669710942656 | 0.779326183599271 | MMP2/EGFR/SH3BP4/EP300/BAIAP2/PDGFRA/CASTOR2 | 13 | FALSE | FALSE |
| robust_down | BP | GO:0006402 | mRNA catabolic process | 39/1829 | 221/10880 | 0.396240391069115 | 0.84588253008364 | 0.781370239316539 | ZFP36L2/TNKS1BP1/NPM1/SND1/DIS3L2/CNOT10/YTHD | 39 | FALSE | FALSE |
| robust_down | BP | GO:0071675 | regulation of mononuclear cell migration | 18/1829 | 99/10880 | 0.397769271564688 | 0.84588253008364 | 0.781370239316539 | CSF1/APOD/DUSP1/ABL2/MMP14/CREB3/CD9/C3AR1/P | 18 | FALSE | FALSE |
| robust_down | BP | GO:0006721 | terpenoid metabolic process | 10/1829 | 53/10880 | 0.399075025398632 | 0.84588253008364 | 0.781370239316539 | LSS/ADH1B/AKR1C1/LDLR/RDH10/RETSAT/AKR1C3/ALD | 10 | FALSE | FALSE |
| robust_down | BP | GO:0032233 | positive regulation of actin filament bundle assembly | 10/1829 | 53/10880 | 0.399075025398632 | 0.84588253008364 | 0.781370239316539 | LPAR1/SORBS3/RAC1/SMAD3/PPM1E/RGCC/FLNA/TGFB | 10 | FALSE | FALSE |
| robust_down | BP | GO:0032507 | maintenance of protein location in cell | 10/1829 | 53/10880 | 0.399075025398632 | 0.84588253008364 | 0.781370239316539 | MORC3/SYNE1/DBN1/TOPORS/SUN2/HNRNPU/SRGN/VI | 10 | FALSE | FALSE |
| robust_down | BP | GO:0051304 | chromosome separation | 10/1829 | 53/10880 | 0.399075025398632 | 0.84588253008364 | 0.781370239316539 | ZW10/CDK5RAP2/DIS3L2/DUSP1/ANAPC5/MAD2L2/NSN | 10 | FALSE | FALSE |
| robust_down | BP | GO:0001909 | leukocyte mediated cytotoxicity | 14/1829 | 76/10880 | 0.39950648939637 | 0.84588253008364 | 0.781370239316539 | ICAM1/CTSH/EMP2/AZGP1/LYST/EBAG9/ARRB2/CTSC/S | 14 | FALSE | FALSE |
| robust_down | BP | GO:0034644 | cellular response to UV | 14/1829 | 76/10880 | 0.39950648939637 | 0.84588253008364 | 0.781370239316539 | MMP2/KDM1A/CREBBP/EP300/ATF4/NPM1/NFATC4/PR | 14 | FALSE | FALSE |
| robust_down | BP | GO:0045639 | positive regulation of myeloid cell differentiation | 14/1829 | 76/10880 | 0.39950648939637 | 0.84588253008364 | 0.781370239316539 | GATA2/KLF10/CTNNBIP1/RIPK1/CSF1/PPP3CA/GLUL/F | 14 | FALSE | FALSE |

| set | ONTOLOGY | ID | Description | GeneRatio | BgRatio | pvalue | p.adjust | qvalue | geneID | Count | contains_NPPA | contains_NPPB |
|---|---|---|---|---|---|---|---|---|---|---|---|---|
| robust_down | BP | GO:0055013 | cardiac muscle cell development | 14/1829 | 76/10880 | 0.39950648939637 | 0.84588253008364 | 0.781370239316539 | MAML1/PDGFRB/PDGFRA/TBX3/MYH6/PLEC/GSK3A/HN | 14 | FALSE | FALSE |
| robust_down | BP | GO:0002433 | immune response-regulating cell surface receptor signal | 4/1829 | 19/10880 | 0.399727264396823 | 0.84588253008364 | 0.781370239316539 | PRKCD/YES1/PTK2/PRKCE | 4 | FALSE | FALSE |
| robust_down | BP | GO:0003148 | outflow tract septum morphogenesis | 4/1829 | 19/10880 | 0.399727264396823 | 0.84588253008364 | 0.781370239316539 | RARA/TGFBR2/ENG/SMAD4 | 4 | FALSE | FALSE |
| robust_down | BP | GO:0009129 | pyrimidine nucleoside monophosphate metabolic proces | 4/1829 | 19/10880 | 0.399727264396823 | 0.84588253008364 | 0.781370239316539 | DPYD/SHMT1/CMPK1/UCK1 | 4 | FALSE | FALSE |
| robust_down | BP | GO:0021772 | olfactory bulb development | 4/1829 | 19/10880 | 0.399727264396823 | 0.84588253008364 | 0.781370239316539 | SKI/RAC1/FUT1/OGDH | 4 | FALSE | FALSE |
| robust_down | BP | GO:0034312 | diol biosynthetic process | 4/1829 | 19/10880 | 0.399727264396823 | 0.84588253008364 | 0.781370239316539 | ACER3/ACER2/SPTLC1/PTS | 4 | FALSE | FALSE |
| robust_down | BP | GO:0035313 | wound healing, spreading of epidermal cells | 4/1829 | 19/10880 | 0.399727264396823 | 0.84588253008364 | 0.781370239316539 | ACVRL1/RREB1/ITGA5/ADAM17 | 4 | FALSE | FALSE |
| robust_down | BP | GO:0038096 | Fc-gamma receptor signaling pathway involved in phago | 4/1829 | 19/10880 | 0.399727264396823 | 0.84588253008364 | 0.781370239316539 | PRKCD/YES1/PTK2/PRKCE | 4 | FALSE | FALSE |
| robust_down | BP | GO:0060117 | auditory receptor cell development | 4/1829 | 19/10880 | 0.399727264396823 | 0.84588253008364 | 0.781370239316539 | MYO7A/SLC4A7/RAC1/TRIOBP | 4 | FALSE | FALSE |
| robust_down | BP | GO:0060343 | trabecula formation | 4/1829 | 19/10880 | 0.399727264396823 | 0.84588253008364 | 0.781370239316539 | MMP2/TEK/TGFBR3/ADAMTS1 | 4 | FALSE | FALSE |
| robust_down | BP | GO:0060907 | positive regulation of macrophage cytokine production | 4/1829 | 19/10880 | 0.399727264396823 | 0.84588253008364 | 0.781370239316539 | SIRT1/TLR4/TICAM1/CD36 | 4 | FALSE | FALSE |
| robust_down | BP | GO:0071379 | cellular response to prostaglandin stimulus | 4/1829 | 19/10880 | 0.399727264396823 | 0.84588253008364 | 0.781370239316539 | AKAP8/PRKCE/AKR1C3/ACACA | 4 | FALSE | FALSE |
| robust_down | BP | GO:0071474 | cellular hyperosmotic response | 4/1829 | 19/10880 | 0.399727264396823 | 0.84588253008364 | 0.781370239316539 | WNK3/ERRFI1/ABCB1/NFAT5 | 4 | FALSE | FALSE |
| robust_down | BP | GO:0099149 | regulation of postsynaptic neurotransmitter receptor int | 4/1829 | 19/10880 | 0.399727264396823 | 0.84588253008364 | 0.781370239316539 | LPAR1/VAC14/RNF220/CBLB | 4 | FALSE | FALSE |
| robust_down | BP | GO:0099170 | postsynaptic modulation of chemical synaptic transmissi | 4/1829 | 19/10880 | 0.399727264396823 | 0.84588253008364 | 0.781370239316539 | CYFIP1/PPP3CA/SLC1A1/SNX14 | 4 | FALSE | FALSE |
| robust_down | BP | GO:0110156 | mRNA methylguanosine-cap decapping | 4/1829 | 19/10880 | 0.399727264396823 | 0.84588253008364 | 0.781370239316539 | EDC4/ZFP36/FMR1/PATL1 | 4 | FALSE | FALSE |
| robust_down | BP | GO:0120255 | olefinic compound biosynthetic process | 4/1829 | 19/10880 | 0.399727264396823 | 0.84588253008364 | 0.781370239316539 | CACNA1H/BMP2/EGR1/AKR1C3 | 4 | FALSE | FALSE |
| robust_down | BP | GO:0031344 | regulation of cell projection organization | 85/1829 | 491/10880 | 0.399877710709052 | 0.84588253008364 | 0.781370239316539 | PMP22/UST/KLF4/NEGR1/WASF2/PALM/SPRY2/KDM1A/ | 85 | FALSE | FALSE |
| robust_down | BP | GO:0018193 | peptidyl-amino acid modification | 55/1829 | 315/10880 | 0.400746323434122 | 0.846923137667658 | 0.782331483659626 | NMT2/GPRC5A/RELA/MORC3/SPRY2/EGFR/HES1/CREBB | 55 | FALSE | FALSE |
| robust_down | BP | GO:0001101 | response to acid chemical | 19/1829 | 105/10880 | 0.401482885986384 | 0.846923137667658 | 0.782331483659626 | MMP2/RELA/EGFR/SH3BP4/EP300/BAIAP2/PDGFRA/FUT | 19 | FALSE | FALSE |
| robust_down | BP | GO:0048193 | Golgi vesicle transport | 49/1829 | 280/10880 | 0.402241498063793 | 0.846923137667658 | 0.782331483659626 | GAS1/RACK1/STX5/ZW10/CNST/LPAR1/RBSN/NAPA/SEC | 49 | FALSE | FALSE |
| robust_down | BP | GO:0000266 | mitochondrial fission | 7/1829 | 36/10880 | 0.402341905882093 | 0.846923137667658 | 0.782331483659626 | DCN/TMEM135/MFF/PPARG/MTFR1/MIEF1/BNIP3 | 7 | FALSE | FALSE |
| robust_down | BP | GO:0005978 | glycogen biosynthetic process | 7/1829 | 36/10880 | 0.402341905882093 | 0.846923137667658 | 0.782331483659626 | IRS1/IRS2/NR1D1/GSK3A/PPP1R3F/EPM2A/INPP5K | 7 | FALSE | FALSE |
| robust_down | BP | GO:0009250 | glucan biosynthetic process | 7/1829 | 36/10880 | 0.402341905882093 | 0.846923137667658 | 0.782331483659626 | IRS1/IRS2/NR1D1/GSK3A/PPP1R3F/EPM2A/INPP5K | 7 | FALSE | FALSE |
| robust_down | BP | GO:0015804 | neutral amino acid transport | 7/1829 | 36/10880 | 0.402341905882093 | 0.846923137667658 | 0.782331483659626 | SLC1A5/SLC7A6/SLC25A13/SLC1A1/NFE2L1/SLC7A8/SLC | 7 | FALSE | FALSE |
| robust_down | BP | GO:0032757 | positive regulation of interleukin-8 production | 7/1829 | 36/10880 | 0.402341905882093 | 0.846923137667658 | 0.782331483659626 | RELA/RIPK1/BCL10/HYAL2/CD14/TLR4/MAVS | 7 | FALSE | FALSE |
| robust_down | BP | GO:0051784 | negative regulation of nuclear division | 7/1829 | 36/10880 | 0.402341905882093 | 0.846923137667658 | 0.782331483659626 | ZW10/RAD1/CDK5RAP2/DUSP1/MAD2L2/IK/SPC24 | 7 | FALSE | FALSE |
| robust_down | BP | GO:0071869 | response to catecholamine | 7/1829 | 36/10880 | 0.402341905882093 | 0.846923137667658 | 0.782331483659626 | PALM/SLC1A1/GNA11/GSK3A/ARRB2/PRKD1/FLNA | 7 | FALSE | FALSE |
| robust_down | BP | GO:0098732 | macromolecule deacylation | 7/1829 | 36/10880 | 0.402341905882093 | 0.846923137667658 | 0.782331483659626 | EP300/TPPP/SIRT1/DESI2/BRMS1/FLNA/ABHD12 | 7 | FALSE | FALSE |
| robust_down | BP | GO:2000404 | regulation of T cell migration | 7/1829 | 36/10880 | 0.402341905882093 | 0.846923137667658 | 0.782331483659626 | APOD/ABL2/IL27RA/SPNS2/SELENOK/RHOA/ADAM17 | 7 | FALSE | FALSE |
| robust_down | BP | GO:0010906 | regulation of glucose metabolic process | 15/1829 | 82/10880 | 0.404092761973195 | 0.849914286713418 | 0.785094508976493 | IRS1/ZFP92/IRS2/EP300/ACACB/FOXO1/IGFBP4/SIRT1 | 15 | FALSE | FALSE |
| robust_down | BP | GO:0055006 | cardiac cell development | 15/1829 | 82/10880 | 0.404092761973195 | 0.849914286713418 | 0.785094508976493 | MAML1/PDGFRB/TGFBR3/PDGFRA/TBX3/MYH6/PLEC/G | 15 | FALSE | FALSE |
| robust_down | BP | GO:0009582 | detection of abiotic stimulus | 11/1829 | 59/10880 | 0.40530368348455 | 0.851071671147468 | 0.786163624036861 | NMT2/JUP/TMEM87A/CEP250/GNAQ/PKD2/RGS9BP/GN | 11 | FALSE | FALSE |
| robust_down | BP | GO:0045185 | maintenance of protein location | 11/1829 | 59/10880 | 0.40530368348455 | 0.851071671147468 | 0.786163624036861 | MORC3/SYNE1/DBN1/TOPORS/SUN2/HNRNPU/SRGN/V | 11 | FALSE | FALSE |
| robust_down | BP | GO:0051928 | positive regulation of calcium ion transport | 11/1829 | 59/10880 | 0.40530368348455 | 0.851071671147468 | 0.786163624036861 | PDGFRB/WNK3/PPP3CA/CASK/PDPK1/CREB3/F2RL3/PD | 11 | FALSE | FALSE |
| robust_down | BP | GO:0061951 | establishment of protein localization to plasma membra | 11/1829 | 59/10880 | 0.40530368348455 | 0.851071671147468 | 0.786163624036861 | RACK1/CNST/LPAR1/ARHGAP44/SYS1/RAB8A/RAB11A/N | 11 | FALSE | FALSE |
| robust_down | BP | GO:0009895 | negative regulation of catabolic process | 52/1829 | 298/10880 | 0.406668909525148 | 0.853590586877021 | 0.788490431502935 | TIMP3/RELA/NUPR1/EGFR/EP300/ACACB/CST3/UBXN1/ | 52 | FALSE | FALSE |
| robust_down | BP | GO:0003013 | circulatory system process | 76/1829 | 439/10880 | 0.407421116218131 | 0.854821258905549 | 0.789627244787583 | GSN/SREBF1/SERPING1/MMP2/ACSM3/CTNNBIP1/COR | 76 | FALSE | FALSE |
| robust_down | BP | GO:0048675 | axon extension | 16/1829 | 88/10880 | 0.408253647124304 | 0.856219390977426 | 0.790918746565602 | DCLK1/CYFIP1/SSNA1/PTPRS/SHTN1/DVL1/ULK1/NGF/ | 16 | FALSE | FALSE |
| robust_down | BP | GO:0051321 | meiotic cell cycle | 27/1829 | 152/10880 | 0.40927177012027 | 0.857585806467226 | 0.792180950666407 | ZW10/RBBP8/RAD1/STK35/MSH6/STAG2/MARF1/DUSP | 27 | FALSE | FALSE |
| robust_down | BP | GO:0051338 | regulation of transferase activity | 40/1829 | 228/10880 | 0.409911801624595 | 0.857585806467226 | 0.792180950666407 | GPRC5A/RPS2/SASH1/PDGFRB/NPM1/RPL5/DEPTOR/EM | 40 | FALSE | FALSE |
| robust_down | BP | GO:0007193 | adenylate cyclase-inhibiting G protein-coupled receptor | 8/1829 | 42/10880 | 0.410714027973573 | 0.857585806467226 | 0.792180950666407 | PALM/GPR146/LPAR1/AKAP12/MARCO/C3AR1/GNAI3/F | 8 | FALSE | FALSE |
| robust_down | BP | GO:0031670 | cellular response to nutrient | 8/1829 | 42/10880 | 0.410714027973573 | 0.857585806467226 | 0.792180950666407 | RXRA/NCOA3/NCOA1/GPRIN3/FOLR2/XBP1/KANK2/PIM | 8 | FALSE | FALSE |
| robust_down | BP | GO:0048146 | positive regulation of fibroblast proliferation | 8/1829 | 42/10880 | 0.410714027973573 | 0.857585806467226 | 0.792180950666407 | EGFR/PDGFRA/ZMIZ1/DHX9/LIG4/TGIF1/PDGFB/S100A6 | 8 | FALSE | FALSE |
| robust_down | BP | GO:0048645 | animal organ formation | 8/1829 | 42/10880 | 0.410714027973573 | 0.857585806467226 | 0.792180950666407 | HES1/SOX17/BMP2/EMP2/TGFBR2/RDH10/PIM1/RBPJ | 8 | FALSE | FALSE |
| robust_down | BP | GO:0071526 | semaphorin-plexin signaling pathway | 8/1829 | 42/10880 | 0.410714027973573 | 0.857585806467226 | 0.792180950666407 | PLXNB1/RAC1/FARP2/ARHGDIA/ECE1/FLNA/MET/RHOA | 8 | FALSE | FALSE |
| robust_down | BP | GO:0071985 | multivesicular body sorting pathway | 8/1829 | 42/10880 | 0.410714027973573 | 0.857585806467226 | 0.792180950666407 | PTPN23/HGS/VPS37C/UBAP1/LYST/SYTL4/CHMP3/STAM | 8 | FALSE | FALSE |
| robust_down | BP | GO:2000242 | negative regulation of reproductive process | 8/1829 | 42/10880 | 0.410714027973573 | 0.857585806467226 | 0.792180950666407 | RAD1/STK35/ADA/SERPINF1/SNAI1/DUSP1/NPR2/TIMP1 | 8 | FALSE | FALSE |
| robust_down | BP | GO:0006720 | isoprenoid metabolic process | 12/1829 | 65/10880 | 0.410735837446364 | 0.857585806467226 | 0.792180950666407 | LSS/ADH1B/AKR1C1/LDLR/PDSS2/RDH10/RETSAT/AKR1 | 12 | FALSE | FALSE |
| robust_down | BP | GO:0045995 | regulation of embryonic development | 12/1829 | 65/10880 | 0.410735837446364 | 0.857585806467226 | 0.792180950666407 | RACK1/HES1/LAMA5/SOX17/RBM19/EHMT1/BAG6/MSX | 12 | FALSE | FALSE |
| robust_down | BP | GO:1903038 | negative regulation of leukocyte cell-cell adhesion | 17/1829 | 94/10880 | 0.412054665106935 | 0.859507161268126 | 0.793955770936596 | KLF4/LRRC32/ANXA1/VSIR/ZC3H12A/DLG5/SLC4A2/CBL | 17 | FALSE | FALSE |
| robust_down | BP | GO:0000096 | sulfur amino acid metabolic process | 5/1829 | 25/10880 | 0.413972629486421 | 0.859507161268126 | 0.793955770936596 | MPST/MTHFR/MTHFD1/NOX4/CTH | 5 | FALSE | FALSE |
| robust_down | BP | GO:0005979 | regulation of glycogen biosynthetic process | 5/1829 | 25/10880 | 0.413972629486421 | 0.859507161268126 | 0.793955770936596 | IRS1/IRS2/GSK3A/PPP1R3F/INPP5K | 5 | FALSE | FALSE |
| robust_down | BP | GO:0006783 | heme biosynthetic process | 5/1829 | 25/10880 | 0.413972629486421 | 0.859507161268126 | 0.793955770936596 | ABCB7/HMBS/NFE2L1/SLC11A2/ALAS1 | 5 | FALSE | FALSE |
| robust_down | BP | GO:0010458 | exit from mitosis | 5/1829 | 25/10880 | 0.413972629486421 | 0.859507161268126 | 0.793955770936596 | EPS8/ZW10/PPP2R2D/NFIA/RGCC | 5 | FALSE | FALSE |
| robust_down | BP | GO:0010962 | regulation of glucan biosynthetic process | 5/1829 | 25/10880 | 0.413972629486421 | 0.859507161268126 | 0.793955770936596 | IRS1/IRS2/GSK3A/PPP1R3F/INPP5K | 5 | FALSE | FALSE |
| robust_down | BP | GO:0032511 | late endosome to vacuole transport via multivesicular b | 5/1829 | 25/10880 | 0.413972629486421 | 0.859507161268126 | 0.793955770936596 | PTPN23/HGS/VPS37C/UBAP1/STAM2 | 5 | FALSE | FALSE |
| robust_down | BP | GO:0044090 | positive regulation of vacuole organization | 5/1829 | 25/10880 | 0.413972629486421 | 0.859507161268126 | 0.793955770936596 | SNX30/MCOLN1/PIP4K2C/ULK1/ANXA2 | 5 | FALSE | FALSE |
| robust_down | BP | GO:0051937 | catecholamine transport | 5/1829 | 25/10880 | 0.413972629486421 | 0.859507161268126 | 0.793955770936596 | MECP2/SLC22A3/ACTB/ADRA2B/KCNB1 | 5 | FALSE | FALSE |
| robust_down | BP | GO:0070741 | response to interleukin-6 | 5/1829 | 25/10880 | 0.413972629486421 | 0.859507161268126 | 0.793955770936596 | PID1/RELA/RIPK1/SMAD4/SOCS3 | 5 | FALSE | FALSE |
| robust_down | BP | GO:0099633 | protein localization to postsynaptic specialization memb | 5/1829 | 25/10880 | 0.413972629486421 | 0.859507161268126 | 0.793955770936596 | GPSM2/EPB41L3/OLFM1/VPS26B/GIT1 | 5 | FALSE | FALSE |
| robust_down | BP | GO:0099645 | neurotransmitter receptor localization to postsynaptic | 5/1829 | 25/10880 | 0.413972629486421 | 0.859507161268126 | 0.793955770936596 | GPSM2/EPB41L3/OLFM1/VPS26B/GIT1 | 5 | FALSE | FALSE |

| set | ONTOLOGY | ID | Description | GeneRatio | BgRatio | pvalue | p.adjust | qvalue | geneID | Count | contains_NPPA | contains_NPPB |
|---|---|---|---|---|---|---|---|---|---|---|---|---|
| robust_down | BP | GO:1902624 | positive regulation of neutrophil migration | 5/1829 | 25/10880 | 0.413972629486421 | 0.859507161268126 | 0.793955770936596 | RAC1/IL1R1/C3AR1/NCKAP1L/SELENOK | 5 | FALSE | FALSE |
| robust_down | BP | GO:0005975 | carbohydrate metabolic process | 74/1829 | 428/10880 | 0.413991223416939 | 0.859507161268126 | 0.793955770936596 | IRS1/PTH1R/NUPR1/ZFP92/MAN1A1/KBTBD2/CHST7/I | 74 | FALSE | FALSE |
| robust_down | BP | GO:0070371 | ERK1 and ERK2 cascade | 36/1829 | 205/10880 | 0.414892749721815 | 0.861031953007053 | 0.795364272523495 | KLF4/ZFP36L2/SPRY2/EGFR/ICAM1/CTSH/AKAP12/TE | 36 | FALSE | FALSE |
| robust_down | BP | GO:0150116 | regulation of cell-substrate junction organization | 13/1829 | 71/10880 | 0.415535475840821 | 0.861727150939086 | 0.79600645031439 | TEK/ARHGAP6/APOD/RAC1/ACVRL1/SMAD3/RHOU/MM | 13 | FALSE | FALSE |
| robust_down | BP | GO:0097529 | myeloid leukocyte migration | 24/1829 | 135/10880 | 0.416594260183321 | 0.861727150939086 | 0.79600645031439 | MMP2/JAGN1/CSF1/EMP2/ANXA1/RAC1/DUSP1/MMP1 | 24 | FALSE | FALSE |
| robust_down | BP | GO:0006576 | biogenic amine metabolic process | 9/1829 | 48/10880 | 0.417604979746898 | 0.861727150939086 | 0.79600645031439 | EPAS1/PDE1B/SLC1A1/MECP2/SLC22A3/NR4A2/SAT1/ | 9 | FALSE | FALSE |
| robust_down | BP | GO:0006687 | glycosphingolipid metabolic process | 9/1829 | 48/10880 | 0.417604979746898 | 0.861727150939086 | 0.79600645031439 | ST6GALNAC3/FUT1/GLA/B4GALT3/PRKCD/NAGLU/LARG | 9 | FALSE | FALSE |
| robust_down | BP | GO:0046425 | regulation of receptor signaling pathway via JAK-STAT | 9/1829 | 48/10880 | 0.417604979746898 | 0.861727150939086 | 0.79600645031439 | HES1/EP300/BCL3/HGS/RAC1/USP1/DOT1L/OCIAD2/SO[illegible] | 9 | FALSE | FALSE |
| robust_down | BP | GO:1905818 | regulation of chromosome separation | 9/1829 | 48/10880 | 0.417604979746898 | 0.861727150939086 | 0.79600645031439 | ZW10/CDK5RAP2/DUSP1/ANAPC5/MAD2L2/NSMCE2/N[illegible] | 9 | FALSE | FALSE |
| robust_down | BP | GO:0048592 | eye morphogenesis | 19/1829 | 106/10880 | 0.41877546963978 | 0.861727150939086 | 0.79600645031439 | SKI/MYO7A/ATF4/TSKU/TOPORS/EPHA2/SLC1A1/IFT12 | 19 | FALSE | FALSE |
| robust_down | BP | GO:0006109 | regulation of carbohydrate metabolic process | 25/1829 | 141/10880 | 0.419093021334531 | 0.861727150939086 | 0.79600645031439 | IRS1/PTH1R/NUPR1/ZFP92/IRS2/EP300/ACACB/FOXO1/ | 25 | FALSE | FALSE |
| robust_down | BP | GO:0007204 | positive regulation of cytosolic calcium ion concentratio | 14/1829 | 77/10880 | 0.419822630823363 | 0.861727150939086 | 0.79600645031439 | GATA2/LPAR1/AGTR1/CD55/ABL2/JPH1/C3AR1/PTGER3 | 14 | FALSE | FALSE |
| robust_down | BP | GO:0090257 | regulation of muscle system process | 33/1829 | 188/10880 | 0.422083361463474 | 0.861727150939086 | 0.79600645031439 | KLF4/JUP/ACACB/ADA/TNFRSF1B/ENO1/PPP3CA/GTF2 | 33 | FALSE | FALSE |
| robust_down | BP | GO:0051058 | negative regulation of small GTPase mediated signal tra | 10/1829 | 54/10880 | 0.423421360312286 | 0.861727150939086 | 0.79600645031439 | SPRY2/RIPOR1/ABL2/ARHGAP44/CD2AP/BCL6/MET/GIT | 10 | FALSE | FALSE |
| robust_down | BP | GO:0051149 | positive regulation of muscle cell differentiation | 10/1829 | 54/10880 | 0.423421360312286 | 0.861727150939086 | 0.79600645031439 | MAML1/SIRT1/MMP14/ENG/ARRB2/LAMB1/PRKD1/CT | 10 | FALSE | FALSE |
| robust_down | BP | GO:0048041 | focal adhesion assembly | 15/1829 | 83/10880 | 0.423687480369538 | 0.861727150939086 | 0.79600645031439 | CORO2B/TEK/ARHGAP6/APOD/RAC1/STON1/ACVRL1/S | 15 | FALSE | FALSE |
| robust_down | BP | GO:0007520 | myoblast fusion | 6/1829 | 31/10880 | 0.424157546313902 | 0.861727150939086 | 0.79600645031439 | ADAMTS5/CACNA1H/NEO1/EHD2/CD9/PLEKHO1 | 6 | FALSE | FALSE |
| robust_down | BP | GO:0007595 | lactation | 6/1829 | 31/10880 | 0.424157546313902 | 0.861727150939086 | 0.79600645031439 | NCOA1/GPAT4/NCOR2/ABCB1/XBP1/ZBTB7B | 6 | FALSE | FALSE |
| robust_down | BP | GO:0010712 | regulation of collagen metabolic process | 6/1829 | 31/10880 | 0.424157546313902 | 0.861727150939086 | 0.79600645031439 | CST3/KLF15/VSIR/ERRFI1/GOT1/RGCC | 6 | FALSE | FALSE |
| robust_down | BP | GO:0031112 | positive regulation of microtubule polymerization or de | 6/1829 | 31/10880 | 0.424157546313902 | 0.861727150939086 | 0.79600645031439 | CDK5RAP2/AKAP9/RAC1/MECP2/MET/GIT1 | 6 | FALSE | FALSE |
| robust_down | BP | GO:0036230 | granulocyte activation | 6/1829 | 31/10880 | 0.424157546313902 | 0.861727150939086 | 0.79600645031439 | ANXA3/ANXA1/PRKCD/PLA2G2A/STXBP3/BCR | 6 | FALSE | FALSE |
| robust_down | BP | GO:0043243 | positive regulation of protein-containing complex disas | 6/1829 | 31/10880 | 0.424157546313902 | 0.861727150939086 | 0.79600645031439 | TOM1/EIF5AL1/CALCOCO2/EIF5A/SETX/BNIP3 | 6 | FALSE | FALSE |
| robust_down | BP | GO:0045648 | positive regulation of erythrocyte differentiation | 6/1829 | 31/10880 | 0.424157546313902 | 0.861727150939086 | 0.79600645031439 | GATA2/GLUL/ACVR1B/FOXO3/NCKAP1L/FAM210B | 6 | FALSE | FALSE |
| robust_down | BP | GO:0046823 | negative regulation of nucleocytoplasmic transport | 6/1829 | 31/10880 | 0.424157546313902 | 0.861727150939086 | 0.79600645031439 | APOD/NUP153/DDX39A/NFKBIA/RANGAP1/CD36 | 6 | FALSE | FALSE |
| robust_down | BP | GO:0048873 | homeostasis of number of cells within a tissue | 6/1829 | 31/10880 | 0.424157546313902 | 0.861727150939086 | 0.79600645031439 | GATA2/CSF1/NFKBIZ/RAC1/AKT3/VPS54 | 6 | FALSE | FALSE |
| robust_down | BP | GO:1903350 | response to dopamine | 6/1829 | 31/10880 | 0.424157546313902 | 0.861727150939086 | 0.79600645031439 | PALM/SLC1A1/GNA11/GSK3A/ARRB2/FLNA | 6 | FALSE | FALSE |
| robust_down | BP | GO:0019221 | cytokine-mediated signaling pathway | 58/1829 | 335/10880 | 0.424404662577224 | 0.861727150939086 | 0.79600645031439 | IRS1/RELA/MORC3/STAT6/AXL/LILRB5/BIRC2/TNIP2/JA | 58 | FALSE | FALSE |
| robust_down | BP | GO:0030307 | positive regulation of cell growth | 21/1829 | 118/10880 | 0.4245648451869 | 0.861727150939086 | 0.79600645031439 | EGFR/CPNE8/SHTN1/IST1/ITSN2/MMP14/NGF/CSNK2A | 21 | FALSE | FALSE |
| robust_down | BP | GO:0006401 | RNA catabolic process | 50/1829 | 288/10880 | 0.424849208989505 | 0.861727150939086 | 0.79600645031439 | ZFP36L2/TNFRSF1B/TNKS1BP1/NPM1/SND1/DIS3L2/CN | 50 | FALSE | FALSE |
| robust_down | BP | GO:0002093 | auditory receptor cell morphogenesis | 3/1829 | 14/10880 | 0.426432026954137 | 0.861727150939086 | 0.79600645031439 | MYO7A/RAC1/TRIOBP | 3 | FALSE | FALSE |
| robust_down | BP | GO:0003188 | heart valve formation | 3/1829 | 14/10880 | 0.426432026954137 | 0.861727150939086 | 0.79600645031439 | OLFM1/SMAD4/RHOA | 3 | FALSE | FALSE |
| robust_down | BP | GO:0006309 | apoptotic DNA fragmentation | 3/1829 | 14/10880 | 0.426432026954137 | 0.861727150939086 | 0.79600645031439 | CECR2/ENDOG/VPS54 | 3 | FALSE | FALSE |
| robust_down | BP | GO:0006878 | intracellular copper ion homeostasis | 3/1829 | 14/10880 | 0.426432026954137 | 0.861727150939086 | 0.79600645031439 | ANKRD9/SLC31A2/CP | 3 | FALSE | FALSE |
| robust_down | BP | GO:0007187 | G protein-coupled receptor signaling pathway, coupled t | 3/1829 | 14/10880 | 0.426432026954137 | 0.861727150939086 | 0.79600645031439 | PTH1R/ANXA1/CCL2 | 3 | FALSE | FALSE |
| robust_down | BP | GO:0007339 | binding of sperm to zona pellucida | 3/1829 | 14/10880 | 0.426432026954137 | 0.861727150939086 | 0.79600645031439 | TCP1/CCT7/VDAC2 | 3 | FALSE | FALSE |
| robust_down | BP | GO:0007340 | acrosome reaction | 3/1829 | 14/10880 | 0.426432026954137 | 0.861727150939086 | 0.79600645031439 | UNC13B/CACNA1H/HVCN1 | 3 | FALSE | FALSE |
| robust_down | BP | GO:0009130 | pyrimidine nucleoside monophosphate biosynthetic pro | 3/1829 | 14/10880 | 0.426432026954137 | 0.861727150939086 | 0.79600645031439 | SHMT1/CMPK1/UCK1 | 3 | FALSE | FALSE |
| robust_down | BP | GO:0009173 | pyrimidine ribonucleoside monophosphate metabolic pr | 3/1829 | 14/10880 | 0.426432026954137 | 0.861727150939086 | 0.79600645031439 | DPYD/CMPK1/UCK1 | 3 | FALSE | FALSE |
| robust_down | BP | GO:0015701 | bicarbonate transport | 3/1829 | 14/10880 | 0.426432026954137 | 0.861727150939086 | 0.79600645031439 | SLC4A7/SLC4A2/BEST1 | 3 | FALSE | FALSE |
| robust_down | BP | GO:0018230 | peptidyl-L-cysteine S-palmitoylation | 3/1829 | 14/10880 | 0.426432026954137 | 0.861727150939086 | 0.79600645031439 | ZDHHC20/ZDHHC2/ZDHHC9 | 3 | FALSE | FALSE |
| robust_down | BP | GO:0018231 | peptidyl-S-diacylglycerol-L-cysteine biosynthetic process | 3/1829 | 14/10880 | 0.426432026954137 | 0.861727150939086 | 0.79600645031439 | ZDHHC20/ZDHHC2/ZDHHC9 | 3 | FALSE | FALSE |
| robust_down | BP | GO:0019433 | triglyceride catabolic process | 3/1829 | 14/10880 | 0.426432026954137 | 0.861727150939086 | 0.79600645031439 | APOB/FUT1/GPIHBP1 | 3 | FALSE | FALSE |
| robust_down | BP | GO:0021756 | striatum development | 3/1829 | 14/10880 | 0.426432026954137 | 0.861727150939086 | 0.79600645031439 | SECISBP2/OGDH/ALDH1A3 | 3 | FALSE | FALSE |
| robust_down | BP | GO:0030878 | thyroid gland development | 3/1829 | 14/10880 | 0.426432026954137 | 0.861727150939086 | 0.79600645031439 | THRA/RAF1/SMAD3 | 3 | FALSE | FALSE |
| robust_down | BP | GO:0035116 | embryonic hindlimb morphogenesis | 3/1829 | 14/10880 | 0.426432026954137 | 0.861727150939086 | 0.79600645031439 | TBX3/MSX1/OSR1 | 3 | FALSE | FALSE |
| robust_down | BP | GO:0035809 | regulation of urine volume | 3/1829 | 14/10880 | 0.426432026954137 | 0.861727150939086 | 0.79600645031439 | HYAL2/INPP5K/HAS2 | 3 | FALSE | FALSE |
| robust_down | BP | GO:0042402 | biogenic amine catabolic process | 3/1829 | 14/10880 | 0.426432026954137 | 0.861727150939086 | 0.79600645031439 | CHDH/PDE1B/SAT1 | 3 | FALSE | FALSE |
| robust_down | BP | GO:0042744 | hydrogen peroxide catabolic process | 3/1829 | 14/10880 | 0.426432026954137 | 0.861727150939086 | 0.79600645031439 | TPO/PRDX6/CAT | 3 | FALSE | FALSE |
| robust_down | BP | GO:0043388 | positive regulation of DNA binding | 3/1829 | 14/10880 | 0.426432026954137 | 0.861727150939086 | 0.79600645031439 | SKI/HES1/PLAUR | 3 | FALSE | FALSE |
| robust_down | BP | GO:0045342 | MHC class II biosynthetic process | 3/1829 | 14/10880 | 0.426432026954137 | 0.861727150939086 | 0.79600645031439 | SIRT1/XBP1/TLR4 | 3 | FALSE | FALSE |
| robust_down | BP | GO:0045591 | positive regulation of regulatory T cell differentiation | 3/1829 | 14/10880 | 0.426432026954137 | 0.861727150939086 | 0.79600645031439 | VSIR/FOXO3/BCL6 | 3 | FALSE | FALSE |
| robust_down | BP | GO:0046479 | glycosphingolipid catabolic process | 3/1829 | 14/10880 | 0.426432026954137 | 0.861727150939086 | 0.79600645031439 | GLA/PRKCD/NEU1 | 3 | FALSE | FALSE |
| robust_down | BP | GO:0048308 | organelle inheritance | 3/1829 | 14/10880 | 0.426432026954137 | 0.861727150939086 | 0.79600645031439 | STX5/YWHAZ/VPS13B | 3 | FALSE | FALSE |
| robust_down | BP | GO:0048313 | Golgi inheritance | 3/1829 | 14/10880 | 0.426432026954137 | 0.861727150939086 | 0.79600645031439 | STX5/YWHAZ/VPS13B | 3 | FALSE | FALSE |
| robust_down | BP | GO:0048714 | positive regulation of oligodendrocyte differentiation | 3/1829 | 14/10880 | 0.426432026954137 | 0.861727150939086 | 0.79600645031439 | TNFRSF1B/RHEB/QKI | 3 | FALSE | FALSE |
| robust_down | BP | GO:0060766 | negative regulation of androgen receptor signaling path | 3/1829 | 14/10880 | 0.426432026954137 | 0.861727150939086 | 0.79600645031439 | SIRT1/NCOR2/HEYL | 3 | FALSE | FALSE |
| robust_down | BP | GO:0060977 | coronary vasculature morphogenesis | 3/1829 | 14/10880 | 0.426432026954137 | 0.861727150939086 | 0.79600645031439 | PDGFRB/TGFBR3/TGFBR1 | 3 | FALSE | FALSE |
| robust_down | BP | GO:0071280 | cellular response to copper ion | 3/1829 | 14/10880 | 0.426432026954137 | 0.861727150939086 | 0.79600645031439 | DAXX/MT1E/NFE2L1 | 3 | FALSE | FALSE |
| robust_down | BP | GO:0071380 | cellular response to prostaglandin E stimulus | 3/1829 | 14/10880 | 0.426432026954137 | 0.861727150939086 | 0.79600645031439 | AKAP8/PRKCE/ACACA | 3 | FALSE | FALSE |
| robust_down | BP | GO:0086069 | bundle of His cell to Purkinje myocyte communication | 3/1829 | 14/10880 | 0.426432026954137 | 0.861727150939086 | 0.79600645031439 | JUP/DSG2/DSP | 3 | FALSE | FALSE |
| robust_down | BP | GO:0140042 | lipid droplet formation | 3/1829 | 14/10880 | 0.426432026954137 | 0.861727150939086 | 0.79600645031439 | NEGR1/AUP1/FITM2 | 3 | FALSE | FALSE |
| robust_down | BP | GO:0140588 | chromatin looping | 3/1829 | 14/10880 | 0.426432026954137 | 0.861727150939086 | 0.79600645031439 | BRD2/NSMCE2/CTCF | 3 | FALSE | FALSE |

| set | ONTOLOGY | ID | Description | GeneRatio | BgRatio | pvalue | p.adjust | qvalue | geneID | Count | contains_NPPA | contains_NPPB |
|---|---|---|---|---|---|---|---|---|---|---|---|---|
| robust_down | BP | GO:1900273 | positive regulation of long-term synaptic potentiation | 3/1829 | 14/10880 | 0.426432026954137 | 0.861727150939086 | 0.79600645031439 | ADCY1/ZDHHC2/EIF2AK4 | 3 | FALSE | FALSE |
| robust_down | BP | GO:1901550 | regulation of endothelial cell development | 3/1829 | 14/10880 | 0.426432026954137 | 0.861727150939086 | 0.79600645031439 | S1PR2/ADD1/TNFRSF1A | 3 | FALSE | FALSE |
| robust_down | BP | GO:1903140 | regulation of establishment of endothelial barrier | 3/1829 | 14/10880 | 0.426432026954137 | 0.861727150939086 | 0.79600645031439 | S1PR2/ADD1/TNFRSF1A | 3 | FALSE | FALSE |
| robust_down | BP | GO:1903523 | negative regulation of blood circulation | 3/1829 | 14/10880 | 0.426432026954137 | 0.861727150939086 | 0.79600645031439 | ZC3H12A/ATP2A2/ATP1A1 | 3 | FALSE | FALSE |
| robust_down | BP | GO:1903541 | regulation of exosomal secretion | 3/1829 | 14/10880 | 0.426432026954137 | 0.861727150939086 | 0.79600645031439 | HGS/SDCBP/ATP9A | 3 | FALSE | FALSE |
| robust_down | BP | GO:1904889 | regulation of excitatory synapse assembly | 3/1829 | 14/10880 | 0.426432026954137 | 0.861727150939086 | 0.79600645031439 | PTPN13/PTPRS/CBLN1 | 3 | FALSE | FALSE |
| robust_down | BP | GO:1990173 | protein localization to nucleoplasm | 3/1829 | 14/10880 | 0.426432026954137 | 0.861727150939086 | 0.79600645031439 | TBRG1/TCP1/CCT7 | 3 | FALSE | FALSE |
| robust_down | BP | GO:2000725 | regulation of cardiac muscle cell differentiation | 3/1829 | 14/10880 | 0.426432026954137 | 0.861727150939086 | 0.79600645031439 | BMP2/ARRB2/SMAD4 | 3 | FALSE | FALSE |
| robust_down | BP | GO:0001704 | formation of primary germ layer | 16/1829 | 89/10880 | 0.427199283511837 | 0.862601061103642 | 0.796813710625526 | KLF4/MMP2/EP300/SOX17/SNAI1/DUSP1/ITGB4/EPHA | 16 | FALSE | FALSE |
| robust_down | BP | GO:0007292 | female gamete generation | 16/1829 | 89/10880 | 0.427199283511837 | 0.862601061103642 | 0.796813710625526 | MMP2/MARF1/ZMIZ1/PAQR5/YTHDC2/SIRT1/NPR2/NR | 16 | FALSE | FALSE |
| robust_down | BP | GO:0006360 | transcription by RNA polymerase I | 11/1829 | 60/10880 | 0.428428184487251 | 0.863390862206807 | 0.7975432765582 | CREBBP/ATF4/RRN3/SF3B1/BAZ1B/TAF1B/BAZ2A/DEDD | 11 | FALSE | FALSE |
| robust_down | BP | GO:0006690 | icosanoid metabolic process | 11/1829 | 60/10880 | 0.428428184487251 | 0.863390862206807 | 0.7975432765582 | AKR1C1/DAGLA/SIRT1/GGT5/ALOX5AP/ABHD12/AKR1C3 | 11 | FALSE | FALSE |
| robust_down | BP | GO:0021766 | hippocampus development | 11/1829 | 60/10880 | 0.428428184487251 | 0.863390862206807 | 0.7975432765582 | PTPRS/EIF2B5/RARA/TSKU/XRN2/NCOA1/FXR2/LARGE | 11 | FALSE | FALSE |
| robust_down | BP | GO:0072527 | pyrimidine-containing compound metabolic process | 11/1829 | 60/10880 | 0.428428184487251 | 0.863390862206807 | 0.7975432765582 | DPYD/SLC4A7/SHMT1/CMPK1/AK3/UCK1/AK9/TPK1/ME | 11 | FALSE | FALSE |
| robust_down | BP | GO:0140374 | antiviral innate immune response | 11/1829 | 60/10880 | 0.428428184487251 | 0.863390862206807 | 0.7975432765582 | RELA/MORC3/UAP1/CLPB/RPSA/NCK1/PRKRA/OTUD4/ | 11 | FALSE | FALSE |
| robust_down | BP | GO:0043604 | amide biosynthetic process | 23/1829 | 130/10880 | 0.429633318770142 | 0.865414860583563 | 0.799412912163353 | SMPD4/COASY/ACACB/ACSL1/ST6GALNAC3/CERS2/ACS | 23 | FALSE | FALSE |
| robust_down | BP | GO:0009615 | response to virus | 54/1829 | 312/10880 | 0.429768412232357 | 0.865414860583563 | 0.799412912163353 | RELA/GPR146/MORC3/DCLK1/AUP1/ILF3/APOB/HES1/E | 54 | FALSE | FALSE |
| robust_down | BP | GO:0007156 | homophilic cell adhesion via plasma membrane adhesio | 17/1829 | 95/10880 | 0.430412247402543 | 0.865745709172056 | 0.799718528169801 | CLSTN2/PCDHGC3/PCDHGB5/PCDHGA4/PTPN23/PCDHG | 17 | FALSE | FALSE |
| robust_down | BP | GO:0033209 | tumor necrosis factor-mediated signaling pathway | 17/1829 | 95/10880 | 0.430412247402543 | 0.865745709172056 | 0.799718528169801 | RELA/BIRC2/BIRC3/RIPK1/TNFRSF1B/ULK1/KRT8/SPAT | 17 | FALSE | FALSE |
| robust_down | BP | GO:0055002 | striated muscle cell development | 24/1829 | 136/10880 | 0.431945493092284 | 0.865745709172056 | 0.799718528169801 | SKI/MAML1/NACA/PDGFRB/PDGFRA/PPP3CA/TBX3/TMO | 24 | FALSE | FALSE |
| robust_down | BP | GO:0007099 | centriole replication | 7/1829 | 37/10880 | 0.431948810068184 | 0.865745709172056 | 0.799718528169801 | CDK5RAP2/NPM1/CEP152/CDK2/POC1B/CEP76/CEP120 | 7 | FALSE | FALSE |
| robust_down | BP | GO:0014044 | Schwann cell development | 7/1829 | 37/10880 | 0.431948810068184 | 0.865745709172056 | 0.799718528169801 | SKI/ITGB4/RAF1/PLEC/PARD3/SOS1/PRX | 7 | FALSE | FALSE |
| robust_down | BP | GO:0032330 | regulation of chondrocyte differentiation | 7/1829 | 37/10880 | 0.431948810068184 | 0.865745709172056 | 0.799718528169801 | ZNF219/SOX5/RFLNB/ACVRL1/SMAD3/TGFBR1/NR5A2 | 7 | FALSE | FALSE |
| robust_down | BP | GO:0035794 | positive regulation of mitochondrial membrane permeal | 7/1829 | 37/10880 | 0.431948810068184 | 0.865745709172056 | 0.799718528169801 | SLC25A4/BNIP3L/GSK3A/RHOT1/ACAA2/BNIP3/VDAC2 | 7 | FALSE | FALSE |
| robust_down | BP | GO:0042398 | modified amino acid biosynthetic process | 7/1829 | 37/10880 | 0.431948810068184 | 0.865745709172056 | 0.799718528169801 | CHDH/ATIC/GGT5/SLC1A1/SHMT1/MTHFD1/FPGS | 7 | FALSE | FALSE |
| robust_down | BP | GO:0042446 | hormone biosynthetic process | 7/1829 | 37/10880 | 0.431948810068184 | 0.865745709172056 | 0.799718528169801 | TPO/CACNA1H/BMP2/EGR1/HSD17B11/ATP1A1/NR5A2 | 7 | FALSE | FALSE |
| robust_down | BP | GO:0043114 | regulation of vascular permeability | 7/1829 | 37/10880 | 0.431948810068184 | 0.865745709172056 | 0.799718528169801 | CTNNBIP1/AKAP12/TEK/GPR4/PLEC/YES1/BCR | 7 | FALSE | FALSE |
| robust_down | BP | GO:0050771 | negative regulation of axonogenesis | 7/1829 | 37/10880 | 0.431948810068184 | 0.865745709172056 | 0.799718528169801 | PTPRS/RGMA/ULK1/PSEN1/ARHGAP4/GDI1/NTN1 | 7 | FALSE | FALSE |
| robust_down | BP | GO:1901532 | regulation of hematopoietic progenitor cell differentiati | 7/1829 | 37/10880 | 0.431948810068184 | 0.865745709172056 | 0.799718528169801 | GATA2/HES1/SETD1A/RARA/SOS1/ITCH/HSPA9 | 7 | FALSE | FALSE |
| robust_down | BP | GO:0002708 | positive regulation of lymphocyte mediated immunity | 12/1829 | 66/10880 | 0.432806643520502 | 0.866790763335074 | 0.80068387996797 | STAT6/MALT1/C3/CD55/RIF1/AZGP1/MAD2L2/IL1R1/EX | 12 | FALSE | FALSE |
| robust_down | BP | GO:0006414 | translational elongation | 12/1829 | 66/10880 | 0.432806643520502 | 0.866790763335074 | 0.80068387996797 | EEF1B2/RACK1/EIF5AL1/SECISBP2/PELO/ALKBH1/SECISB | 12 | FALSE | FALSE |
| robust_down | BP | GO:0010975 | regulation of neuron projection development | 57/1829 | 330/10880 | 0.43316086350645 | 0.866907231217194 | 0.800791465281165 | PMP22/UST/KLF4/NEGR1/KDM1A/PLXNB1/HES1/PTPRS/ | 57 | FALSE | FALSE |
| robust_down | BP | GO:0002244 | hematopoietic progenitor cell differentiation | 18/1829 | 101/10880 | 0.433369498858042 | 0.866907231217194 | 0.800791465281165 | GATA2/HES1/SETD1A/PDGFRA/RARA/CHD2/HYAL2/XRCC | 18 | FALSE | FALSE |
| robust_down | BP | GO:0036503 | ERAD pathway | 18/1829 | 101/10880 | 0.433369498858042 | 0.866907231217194 | 0.800791465281165 | MAN1A1/AUP1/UFD1/UBXN1/FAM8A1/BAG6/HM13/ED | 18 | FALSE | FALSE |
| robust_down | BP | GO:0046889 | positive regulation of lipid biosynthetic process | 13/1829 | 72/10880 | 0.436685436179681 | 0.872696539738793 | 0.806139244936281 | SREBF1/GPR146/PRKCD/LDLR/MBTPS1/ADGRF5/NR1D1/ | 13 | FALSE | FALSE |
| robust_down | BP | GO:0086003 | cardiac muscle cell contraction | 13/1829 | 72/10880 | 0.436685436179681 | 0.872696539738793 | 0.806139244936281 | GSN/JUP/SCN3A/AKAP9/ATP2A2/DSG2/KCNJ8/ATP1A1/ | 13 | FALSE | FALSE |
| robust_down | BP | GO:0051962 | positive regulation of nervous system development | 34/1829 | 195/10880 | 0.436771662329972 | 0.872696539738793 | 0.806139244936281 | CLSTN2/RELA/KDM1A/NLGN2/PLXNB1/HES1/PARP6/BAI | 34 | FALSE | FALSE |
| robust_down | BP | GO:0051301 | cell division | 81/1829 | 472/10880 | 0.437384433142062 | 0.872995770813198 | 0.806415654777959 | GPSM2/ZFP36L2/STAG1/RACK1/PTCH1/SSNA1/ANKLE2/ | 81 | FALSE | FALSE |
| robust_down | BP | GO:0010332 | response to gamma radiation | 8/1829 | 43/10880 | 0.438187268046071 | 0.872995770813198 | 0.806415654777959 | KDM1A/WRN/EGR1/XRCC5/LIG4/TLK2/DCUN1D3/ELK1 | 8 | FALSE | FALSE |
| robust_down | BP | GO:1903747 | regulation of establishment of protein localization to m | 8/1829 | 43/10880 | 0.438187268046071 | 0.872995770813198 | 0.806415654777959 | SREBF1/RHOU/BNIP3L/GSK3A/ARIH2/RNF31/UBE2L3/D | 8 | FALSE | FALSE |
| robust_down | BP | GO:0043487 | regulation of RNA stability | 28/1829 | 160/10880 | 0.44003204809768 | 0.872995770813198 | 0.806415654777959 | ZFP36L2/TNFRSF1B/TNKS1BP1/NPM1/DIS3L2/CNOT10/ | 28 | FALSE | FALSE |
| robust_down | BP | GO:0043269 | regulation of monoatomic ion transport | 45/1829 | 260/10880 | 0.440251115061553 | 0.872995770813198 | 0.806415654777959 | HES1/ATF4/PDGFRB/KCNIP2/WNK3/PPP3CA/KCNJ11/AH | 45 | FALSE | FALSE |
| robust_down | BP | GO:0001779 | natural killer cell differentiation | 4/1829 | 20/10880 | 0.440479139164432 | 0.872995770813198 | 0.806415654777959 | AXL/PBX1/IL15RA/SP3 | 4 | FALSE | FALSE |
| robust_down | BP | GO:0002063 | chondrocyte development | 4/1829 | 20/10880 | 0.440479139164432 | 0.872995770813198 | 0.806415654777959 | TSKU/RFLNB/TGFBR2/MEX3C | 4 | FALSE | FALSE |
| robust_down | BP | GO:0002230 | positive regulation of defense response to virus by host | 4/1829 | 20/10880 | 0.440479139164432 | 0.872995770813198 | 0.806415654777959 | ZC3H12A/EIF2AK4/SELENOK/MAVS | 4 | FALSE | FALSE |
| robust_down | BP | GO:0006730 | one-carbon metabolic process | 4/1829 | 20/10880 | 0.440479139164432 | 0.872995770813198 | 0.806415654777959 | SHMT1/MTHFR/MTHFD1/FPGS | 4 | FALSE | FALSE |
| robust_down | BP | GO:0014829 | vascular associated smooth muscle contraction | 4/1829 | 20/10880 | 0.440479139164432 | 0.872995770813198 | 0.806415654777959 | ADRA2B/RAP1GDS1/RHOA/CD38 | 4 | FALSE | FALSE |
| robust_down | BP | GO:0032958 | inositol phosphate biosynthetic process | 4/1829 | 20/10880 | 0.440479139164432 | 0.872995770813198 | 0.806415654777959 | PTH1R/IP6K1/PTAFR/PPIP5K2 | 4 | FALSE | FALSE |
| robust_down | BP | GO:0036315 | cellular response to sterol | 4/1829 | 20/10880 | 0.440479139164432 | 0.872995770813198 | 0.806415654777959 | PTCH1/ABCA1/RORA/NFE2L1 | 4 | FALSE | FALSE |
| robust_down | BP | GO:0044273 | sulfur compound catabolic process | 4/1829 | 20/10880 | 0.440479139164432 | 0.872995770813198 | 0.806415654777959 | MPST/GGT5/FITM2/MLYCD | 4 | FALSE | FALSE |
| robust_down | BP | GO:0048169 | regulation of long-term neuronal synaptic plasticity | 4/1829 | 20/10880 | 0.440479139164432 | 0.872995770813198 | 0.806415654777959 | FXR2/FMR1/RAB8A/RAB11A | 4 | FALSE | FALSE |
| robust_down | BP | GO:0055003 | cardiac myofibril assembly | 4/1829 | 20/10880 | 0.440479139164432 | 0.872995770813198 | 0.806415654777959 | PDGFRB/PDGFRA/SMAD4/MEF2A | 4 | FALSE | FALSE |
| robust_down | BP | GO:0060384 | innervation | 4/1829 | 20/10880 | 0.440479139164432 | 0.872995770813198 | 0.806415654777959 | VCAM1/NPR2/ECE1/FBXO45 | 4 | FALSE | FALSE |
| robust_down | BP | GO:0062009 | secondary palate development | 4/1829 | 20/10880 | 0.440479139164432 | 0.872995770813198 | 0.806415654777959 | LRRC32/TGFBR3/TGFBR2/SMAD4 | 4 | FALSE | FALSE |
| robust_down | BP | GO:0090141 | positive regulation of mitochondrial fission | 4/1829 | 20/10880 | 0.440479139164432 | 0.872995770813198 | 0.806415654777959 | DCN/MFF/MIEF1/BNIP3 | 4 | FALSE | FALSE |
| robust_down | BP | GO:0099171 | presynaptic modulation of chemical synaptic transmissi | 4/1829 | 20/10880 | 0.440479139164432 | 0.872995770813198 | 0.806415654777959 | ADCY1/FXR2/FMR1/GIT1 | 4 | FALSE | FALSE |
| robust_down | BP | GO:0140112 | extracellular vesicle biogenesis | 4/1829 | 20/10880 | 0.440479139164432 | 0.872995770813198 | 0.806415654777959 | HGS/SDCBP/RAB11A/ATP9A | 4 | FALSE | FALSE |
| robust_down | BP | GO:0160240 | RNA polymerase II transcription initiation surveillance | 4/1829 | 20/10880 | 0.440479139164432 | 0.872995770813198 | 0.806415654777959 | INTS1/INTS6/INTS12/INTS8 | 4 | FALSE | FALSE |
| robust_down | BP | GO:0045664 | regulation of neuron differentiation | 21/1829 | 119/10880 | 0.441024680468732 | 0.873740937506873 | 0.807103990400294 | GATA2/HES1/PBX1/PTBP1/CDK5RAP2/BMP2/RARA/RAC | 21 | FALSE | FALSE |
| robust_down | BP | GO:0034762 | regulation of transmembrane transport | 46/1829 | 266/10880 | 0.441475205849776 | 0.874297361930783 | 0.807617978418499 | PID1/IRS1/IRS2/C3/ACSL1/KCNIP2/WNK3/PPP3CA/KL | 46 | FALSE | FALSE |
| robust_down | BP | GO:0031396 | regulation of protein ubiquitination | 29/1829 | 166/10880 | 0.441814297315555 | 0.874632759918192 | 0.807927796858256 | SPRY2/KDM1A/RPS2/MALT1/SASH1/BIRC2/BIRC3/UBX | 29 | FALSE | FALSE |
| robust_down | BP | GO:0032007 | negative regulation of TOR signaling | 15/1829 | 84/10880 | 0.443297874687888 | 0.876325000862322 | 0.809490976926966 | SH3BP4/SZT2/DEPTOR/NPC1/SIRT1/CASTOR2/YWHAZ/ | 15 | FALSE | FALSE |

| set | ONTOLOGY | ID | Description | GeneRatio | BgRatio | pvalue | p.adjust | qvalue | geneID | Count | contains_NPPA | contains_NPPB |
|---|---|---|---|---|---|---|---|---|---|---|---|---|
| robust_down | BP | GO:0071482 | cellular response to light stimulus | 15/1829 | 84/10880 | 0.443297874687888 | 0.876325000862322 | 0.809490976926966 | NMT2/MMP2/KDM1A/CREBBP/EP300/ATF4/NPM1/NFA | 15 | FALSE | FALSE |
| robust_down | BP | GO:0002011 | morphogenesis of an epithelial sheet | 9/1829 | 49/10880 | 0.44334936488416 | 0.876325000862322 | 0.809490976926966 | DVL1/ACVRL1/SOS1/FLNA/MEGF8/RREB1/RHOA/ITGA5 | 9 | FALSE | FALSE |
| robust_down | BP | GO:0006890 | retrograde vesicle-mediated transport, Golgi to endopla | 9/1829 | 49/10880 | 0.44334936488416 | 0.876325000862322 | 0.809490976926966 | STX5/ZW10/SEC22B/PLPP3/RINT1/ERGIC1/ARF3/ATP9A | 9 | FALSE | FALSE |
| robust_down | BP | GO:0000045 | autophagosome assembly | 23/1829 | 131/10880 | 0.445343196914381 | 0.879928486848084 | 0.81281963854005 | SNX30/NUPR1/TOM1/EP300/TBC1D12/DEPTOR/SEC22B | 23 | FALSE | FALSE |
| robust_down | BP | GO:0019079 | viral genome replication | 16/1829 | 90/10880 | 0.446156972464803 | 0.881198497167929 | 0.813992789931951 | ILF3/CTBP2/TMEM39A/ZC3H12A/IFITM2/FMR1/DDX5/N | 16 | FALSE | FALSE |
| robust_down | BP | GO:0002090 | regulation of receptor internalization | 10/1829 | 55/10880 | 0.447728115002915 | 0.881942355273871 | 0.814679916767636 | LPAR1/ANXA2/VAC14/RNF220/TBC1D5/FMR1/SDCBP/C[illegible] | 10 | FALSE | FALSE |
| robust_down | BP | GO:0002720 | positive regulation of cytokine production involved in | 10/1829 | 55/10880 | 0.447728115002915 | 0.881942355273871 | 0.814679916767636 | MALT1/CD55/BCL10/SIRT1/IL1R1/IL18R1/TLR4/TICAM1 | 10 | FALSE | FALSE |
| robust_down | BP | GO:0021675 | nerve development | 10/1829 | 55/10880 | 0.447728115002915 | 0.881942355273871 | 0.814679916767636 | HES1/LPAR1/VCAM1/MAFB/NGF/NPR2/NAGLU/ECE1/LA | 10 | FALSE | FALSE |
| robust_down | BP | GO:0035904 | aorta development | 10/1829 | 55/10880 | 0.447728115002915 | 0.881942355273871 | 0.814679916767636 | HES1/PDGFRB/TGFBR2/ACVRL1/PKD2/ENG/NAGLU/SNX | 10 | FALSE | FALSE |
| robust_down | BP | GO:0060415 | muscle tissue morphogenesis | 10/1829 | 55/10880 | 0.447728115002915 | 0.881942355273871 | 0.814679916767636 | TGFBR3/BMP2/MYH6/ENG/NAGLU/SMAD4/TGFBR1/DS[illegible] | 10 | FALSE | FALSE |
| robust_down | BP | GO:0070301 | cellular response to hydrogen peroxide | 10/1829 | 55/10880 | 0.447728115002915 | 0.881942355273871 | 0.814679916767636 | KLF4/RELA/RIPK1/PRKCD/SIRT1/MAP3K5/CAT/SETX/BNI | 10 | FALSE | FALSE |
| robust_down | BP | GO:0043549 | regulation of kinase activity | 33/1829 | 190/10880 | 0.448208272420941 | 0.881942355273871 | 0.814679916767636 | GPRC5A/SASH1/PDGFRB/NPM1/DEPTOR/EMP2/HGS/DU | 33 | FALSE | FALSE |
| robust_down | BP | GO:0043200 | response to amino acid | 17/1829 | 96/10880 | 0.448778879051232 | 0.881942355273871 | 0.814679916767636 | MMP2/RELA/EGFR/SH3BP4/EP300/BAIAP2/PDGFRA/FU | 17 | FALSE | FALSE |
| robust_down | BP | GO:0006816 | calcium ion transport | 43/1829 | 249/10880 | 0.449139992930696 | 0.881942355273871 | 0.814679916767636 | CALHM2/HES1/MCOLN1/PDGFRB/CACNA1H/WNK3/PPP | 43 | FALSE | FALSE |
| robust_down | BP | GO:0048284 | organelle fusion | 25/1829 | 143/10880 | 0.449184842173937 | 0.881942355273871 | 0.814679916767636 | PID1/TOM1/STX5/ATL3/DOC2B/RPH3AL/STX8/ANKRD27 | 25 | FALSE | FALSE |
| robust_down | BP | GO:0141188 | nucleic acid catabolic process | 53/1829 | 308/10880 | 0.449194554043121 | 0.881942355273871 | 0.814679916767636 | ZFP36L2/CECR2/TNFRSF1B/TNKS1BP1/NPM1/SND1/DIS | 53 | FALSE | FALSE |
| robust_down | BP | GO:0002209 | behavioral defense response | 5/1829 | 26/10880 | 0.449614315409365 | 0.881942355273871 | 0.814679916767636 | EP300/SLC1A1/MECP2/DPP4/LARGE1 | 5 | FALSE | FALSE |
| robust_down | BP | GO:0006023 | aminoglycan biosynthetic process | 5/1829 | 26/10880 | 0.449614315409365 | 0.881942355273871 | 0.814679916767636 | B3GNT7/HS3ST3B1/PDGFB/HAS2/AP2A1 | 5 | FALSE | FALSE |
| robust_down | BP | GO:0009218 | pyrimidine ribonucleotide metabolic process | 5/1829 | 26/10880 | 0.449614315409365 | 0.881942355273871 | 0.814679916767636 | DPYD/CMPK1/AK3/UCK1/AK9 | 5 | FALSE | FALSE |
| robust_down | BP | GO:0031294 | lymphocyte costimulation | 5/1829 | 26/10880 | 0.449614315409365 | 0.881942355273871 | 0.814679916767636 | CD320/MAP3K8/DPP4/YES1/PDPK1 | 5 | FALSE | FALSE |
| robust_down | BP | GO:0045116 | protein neddylation | 5/1829 | 26/10880 | 0.449614315409365 | 0.881942355273871 | 0.814679916767636 | EPAS1/RPL5/DCUN1D5/DCUN1D3/COPS3 | 5 | FALSE | FALSE |
| robust_down | BP | GO:0050654 | chondroitin sulfate proteoglycan metabolic process | 5/1829 | 26/10880 | 0.449614315409365 | 0.881942355273871 | 0.814679916767636 | CHST7/DSEL/CSGALNACT2/CHST3/DSE | 5 | FALSE | FALSE |
| robust_down | BP | GO:1903055 | positive regulation of extracellular matrix organization | 5/1829 | 26/10880 | 0.449614315409365 | 0.881942355273871 | 0.814679916767636 | BMP2/SMAD3/SMAD4/RGCC/TGFBR1 | 5 | FALSE | FALSE |
| robust_down | BP | GO:0002685 | regulation of leukocyte migration | 26/1829 | 149/10880 | 0.450956001974226 | 0.883652548310933 | 0.816259679790422 | ICAM1/ADA/CSF1/LYVE1/APOD/ANXA1/RAC1/DUSP1/A[illegible] | 26 | FALSE | FALSE |
| robust_down | BP | GO:0071466 | cellular response to xenobiotic stimulus | 18/1829 | 102/10880 | 0.451197607020745 | 0.883652548310933 | 0.816259679790422 | AKR1C1/PPP1R14A/ADA/AOX1/ACSL1/TPMT/FUT1/FMC | 18 | FALSE | FALSE |
| robust_down | BP | GO:0002218 | activation of innate immune response | 45/1829 | 261/10880 | 0.451442005599872 | 0.883652548310933 | 0.816259679790422 | PEPD/RELA/PTPRS/CREBBP/BIRC2/GPATCH3/EP300/UF | 45 | FALSE | FALSE |
| robust_down | BP | GO:0034248 | regulation of amide metabolic process | 11/1829 | 61/10880 | 0.451515070774828 | 0.883652548310933 | 0.816259679790422 | RELA/SP1/PRKCD/GSK3A/ORMDL2/SAMD8/TPK1/NSMA | 11 | FALSE | FALSE |
| robust_down | BP | GO:0045911 | positive regulation of DNA recombination | 11/1829 | 61/10880 | 0.451515070774828 | 0.883652548310933 | 0.816259679790422 | STAT6/CREBBP/EPC1/RIF1/TRRAP/ACTB/MAD2L2/MDC1 | 11 | FALSE | FALSE |
| robust_down | BP | GO:0048661 | positive regulation of smooth muscle cell proliferation | 11/1829 | 61/10880 | 0.451515070774828 | 0.883652548310933 | 0.816259679790422 | MMP2/PDGFRB/FOXJ2/MAP3K5/IRAK1/ADAMTS1/XBP1 | 11 | FALSE | FALSE |
| robust_down | BP | GO:0002532 | production of molecular mediator involved in inflammat | 12/1829 | 67/10880 | 0.45484152891895 | 0.88416627679107 | 0.816734228124489 | RELA/APOD/ZC3H12A/ZFP36/ALOX5AP/TLR4/VAMP8/N | 12 | FALSE | FALSE |
| robust_down | BP | GO:0050848 | regulation of calcium-mediated signaling | 12/1829 | 67/10880 | 0.45484152891895 | 0.88416627679107 | 0.816734228124489 | NEGR1/PTBP1/ADA/PDGFRB/PDGFRA/PPP3CA/LMCD1/[illegible] | 12 | FALSE | FALSE |
| robust_down | BP | GO:0002269 | leukocyte activation involved in inflammatory response | 6/1829 | 32/10880 | 0.456230071319851 | 0.88416627679107 | 0.816734228124489 | CALHM2/LDLR/NR1D1/NAGLU/CTSC/KCNJ8 | 6 | FALSE | FALSE |
| robust_down | BP | GO:0006904 | vesicle docking involved in exocytosis | 6/1829 | 32/10880 | 0.456230071319851 | 0.88416627679107 | 0.816734228124489 | UNC13B/RAB8A/RAB11A/STXBP3/EXOC3/KCNB1 | 6 | FALSE | FALSE |
| robust_down | BP | GO:0010665 | regulation of cardiac muscle cell apoptotic process | 6/1829 | 32/10880 | 0.456230071319851 | 0.88416627679107 | 0.816734228124489 | NUPR1/ATP2A2/MAP3K5/PDPK1/SMAD4/BNIP3 | 6 | FALSE | FALSE |
| robust_down | BP | GO:0043647 | inositol phosphate metabolic process | 6/1829 | 32/10880 | 0.456230071319851 | 0.88416627679107 | 0.816734228124489 | PTH1R/IP6K1/NUDT4/PTAFR/PPIP5K2/OCRL | 6 | FALSE | FALSE |
| robust_down | BP | GO:0071539 | protein localization to centrosome | 6/1829 | 32/10880 | 0.456230071319851 | 0.88416627679107 | 0.816734228124489 | CEP250/MCPH1/RAB11A/PCM1/DCTN2/CEP350 | 6 | FALSE | FALSE |
| robust_down | BP | GO:1902410 | mitotic cytokinetic process | 6/1829 | 32/10880 | 0.456230071319851 | 0.88416627679107 | 0.816734228124489 | IST1/RAB11A/CHMP3/IQGAP1/MTMR3/RHOA | 6 | FALSE | FALSE |
| robust_down | BP | GO:1902622 | regulation of neutrophil migration | 6/1829 | 32/10880 | 0.456230071319851 | 0.88416627679107 | 0.816734228124489 | RAC1/DPP4/IL1R1/C3AR1/NCKAP1L/SELENOK | 6 | FALSE | FALSE |
| robust_down | BP | GO:0000380 | alternative mRNA splicing, via spliceosome | 13/1829 | 73/10880 | 0.457800955428427 | 0.88416627679107 | 0.816734228124489 | CDK13/PTBP1/PUF60/RBM19/RBM17/FMR1/DHX9/HN | 13 | FALSE | FALSE |
| robust_down | BP | GO:0021761 | limbic system development | 13/1829 | 73/10880 | 0.457800955428427 | 0.88416627679107 | 0.816734228124489 | PTPRS/EIF2B5/RARA/TSKU/TBX3/XRN2/NCOA1/FXR2/ | 13 | FALSE | FALSE |
| robust_down | BP | GO:0099173 | postsynapse organization | 31/1829 | 179/10880 | 0.458644892753469 | 0.88416627679107 | 0.816734228124489 | WASF2/MUSK/NLGN2/PTPRS/LAMA5/BAIAP2/RPS6KA5/ | 31 | FALSE | FALSE |
| robust_down | BP | GO:0006814 | sodium ion transport | 22/1829 | 126/10880 | 0.459321603364245 | 0.88416627679107 | 0.816734228124489 | SLC9A7/MCOLN1/SLC5A6/WNK3/PPP3CA/SCN3A/SLC4A | 22 | FALSE | FALSE |
| robust_down | BP | GO:0006112 | energy reserve metabolic process | 14/1829 | 79/10880 | 0.460461977137338 | 0.88416627679107 | 0.816734228124489 | PID1/IRS1/IRS2/GFPT2/PPP1CC/PYGL/ADGRF5/NR1D1/ | 14 | FALSE | FALSE |
| robust_down | BP | GO:1903312 | negative regulation of mRNA metabolic process | 14/1829 | 79/10880 | 0.460461977137338 | 0.88416627679107 | 0.816734228124489 | PTBP1/NPM1/HNRNPK/ZFP36/SECISBP2/DHX9/HNRNPU | 14 | FALSE | FALSE |
| robust_down | BP | GO:0010658 | striated muscle cell apoptotic process | 7/1829 | 38/10880 | 0.461348195604626 | 0.88416627679107 | 0.816734228124489 | NUPR1/NACA/ATP2A2/MAP3K5/PDPK1/SMAD4/BNIP3 | 7 | FALSE | FALSE |
| robust_down | BP | GO:0019233 | sensory perception of pain | 7/1829 | 38/10880 | 0.461348195604626 | 0.88416627679107 | 0.816734228124489 | NLGN2/MECP2/NGF/ABCB1/ARRB2/POMK/CCL2 | 7 | FALSE | FALSE |
| robust_down | BP | GO:0032509 | endosome transport via multivesicular body sorting pat | 7/1829 | 38/10880 | 0.461348195604626 | 0.88416627679107 | 0.816734228124489 | PTPN23/HGS/VPS37C/UBAP1/LYST/CHMP3/STAM2 | 7 | FALSE | FALSE |
| robust_down | BP | GO:0042073 | intraciliary transport | 7/1829 | 38/10880 | 0.461348195604626 | 0.88416627679107 | 0.816734228124489 | WDR19/SSNA1/IFT122/TUB/IFT140/PCM1/WDR35 | 7 | FALSE | FALSE |
| robust_down | BP | GO:1903214 | regulation of protein targeting to mitochondrion | 7/1829 | 38/10880 | 0.461348195604626 | 0.88416627679107 | 0.816734228124489 | SREBF1/RHOU/BNIP3L/GSK3A/ARIH2/RNF31/UBE2L3 | 7 | FALSE | FALSE |
| robust_down | BP | GO:2000243 | positive regulation of reproductive process | 7/1829 | 38/10880 | 0.461348195604626 | 0.88416627679107 | 0.816734228124489 | DHX37/CACNA1H/YTHDC2/MSX1/NPR2/ACVR1B/ABCB1 | 7 | FALSE | FALSE |
| robust_down | BP | GO:0021953 | central nervous system neuron differentiation | 24/1829 | 138/10880 | 0.462686770190599 | 0.88416627679107 | 0.816734228124489 | GATA2/PTCH1/LHX6/HES1/SZT2/BMP2/ZMIZ1/TSKU/RA | 24 | FALSE | FALSE |
| robust_down | BP | GO:0032006 | regulation of TOR signaling | 24/1829 | 138/10880 | 0.462686770190599 | 0.88416627679107 | 0.816734228124489 | SH3BP4/EP300/SZT2/DEPTOR/NPC1/RHEB/SIRT1/CAST | 24 | FALSE | FALSE |
| robust_down | BP | GO:0042391 | regulation of membrane potential | 47/1829 | 274/10880 | 0.464579052927048 | 0.88416627679107 | 0.816734228124489 | DCN/PID1/RACK1/NLGN2/JUP/BAIAP2/UNC13B/KCNIP | 47 | FALSE | FALSE |
| robust_down | BP | GO:0031398 | positive regulation of protein ubiquitination | 16/1829 | 91/10880 | 0.465083738774063 | 0.88416627679107 | 0.816734228124489 | KDM1A/RPS2/MALT1/BIRC2/BIRC3/NPM1/BCL10/NGF/ | 16 | FALSE | FALSE |
| robust_down | BP | GO:0071887 | leukocyte apoptotic process | 16/1829 | 91/10880 | 0.465083738774063 | 0.88416627679107 | 0.816734228124489 | AXL/IRS2/RIPK1/ADA/NFKBIZ/ANXA1/BCL3/BCL10/SIRT | 16 | FALSE | FALSE |
| robust_down | BP | GO:0009880 | embryonic pattern specification | 8/1829 | 44/10880 | 0.465488400732512 | 0.88416627679107 | 0.816734228124489 | PTCH1/LAMA5/TBX3/SMAD3/SMAD5/MEIS3P1/PCSK6/ | 8 | FALSE | FALSE |
| robust_down | BP | GO:0071470 | cellular response to osmotic stress | 8/1829 | 44/10880 | 0.465488400732512 | 0.88416627679107 | 0.816734228124489 | WNK3/PKD2/ERRFI1/ABCB1/LRRC8C/VPS13A/NFAT5/AT | 8 | FALSE | FALSE |
| robust_down | BP | GO:0045637 | regulation of myeloid cell differentiation | 26/1829 | 150/10880 | 0.465709240942108 | 0.88416627679107 | 0.816734228124489 | GATA2/KLF10/CTNNBIP1/RIPK1/CSF1/KLF13/PPP3CA/ | 26 | FALSE | FALSE |
| robust_down | BP | GO:0033002 | muscle cell proliferation | 27/1829 | 156/10880 | 0.467111923156785 | 0.88416627679107 | 0.816734228124489 | KLF4/MMP2/SKI/CTNNBIP1/PDGFRB/TGFBR3/BMP2/AP | 27 | FALSE | FALSE |
| robust_down | BP | GO:0120032 | regulation of plasma membrane bounded cell projection | 27/1829 | 156/10880 | 0.467111923156785 | 0.88416627679107 | 0.816734228124489 | WASF2/PALM/EPS8/CDC42EP2/CYFIP1/ICAM1/LPAR1/R | 27 | FALSE | FALSE |
| robust_down | BP | GO:0007229 | integrin-mediated signaling pathway | 17/1829 | 97/10880 | 0.467115535485063 | 0.88416627679107 | 0.816734228124489 | LIMS2/ADAM15/LAMA5/EMP2/ITGB4/PLPP3/LAMB1/CD | 17 | FALSE | FALSE |
| robust_down | BP | GO:0009636 | response to toxic substance | 28/1829 | 162/10880 | 0.468450839242767 | 0.88416627679107 | 0.816734228124489 | NUPR1/AIFM2/KDM1A/PTPN13/FBLN5/UBIAD1/ATF4/M | 28 | FALSE | FALSE |

| set | ONTOLOGY | ID | Description | GeneRatio | BgRatio | pvalue | p.adjust | qvalue | geneID | Count | contains_NPPA | contains_NPPB |
|---|---|---|---|---|---|---|---|---|---|---|---|---|
| robust_down | BP | GO:0006801 | superoxide metabolic process | 9/1829 | 50/10880 | 0.468946960919752 | 0.88416627679107 | 0.816734228124489 | FBLN5/RAC1/PRKCD/SLC1A1/NOX4/NAGLU/PRKCE/CYB[illegible] | 9 | FALSE | FALSE |
| robust_down | BP | GO:0008652 | amino acid biosynthetic process | 9/1829 | 50/10880 | 0.468946960919752 | 0.88416627679107 | 0.816734228124489 | DPYD/BCAT1/GLUL/SHMT1/GLUD1/MTHFR/GOT1/MTH[illegible] | 9 | FALSE | FALSE |
| robust_down | BP | GO:0034103 | regulation of tissue remodeling | 9/1829 | 50/10880 | 0.468946960919752 | 0.88416627679107 | 0.816734228124489 | CST3/PPP3CA/SYT7/SLC4A2/PPARG/TMBIM1/BCR/GPN | 9 | FALSE | FALSE |
| robust_down | BP | GO:0042987 | amyloid precursor protein catabolic process | 9/1829 | 50/10880 | 0.468946960919752 | 0.88416627679107 | 0.816734228124489 | RELA/SP1/FLOT2/PSEN1/GSK3A/DHCR24/SPON1/ADAM | 9 | FALSE | FALSE |
| robust_down | BP | GO:0043297 | apical junction assembly | 9/1829 | 50/10880 | 0.468946960919752 | 0.88416627679107 | 0.816734228124489 | SNAI1/RAC1/ACVRL1/EPHA2/RPS6/PARD3/DLG5/NPHP4 | 9 | FALSE | FALSE |
| robust_down | BP | GO:0061035 | regulation of cartilage development | 9/1829 | 50/10880 | 0.468946960919752 | 0.88416627679107 | 0.816734228124489 | BMP2/ZNF219/RARA/SOX5/RFLNB/ACVRL1/SMAD3/TGF | 9 | FALSE | FALSE |
| robust_down | BP | GO:0072698 | protein localization to microtubule cytoskeleton | 9/1829 | 50/10880 | 0.468946960919752 | 0.88416627679107 | 0.816734228124489 | DVL1/CEP250/MCPH1/RAB11A/HNRNPU/PCM1/DCTN2/ | 9 | FALSE | FALSE |
| robust_down | BP | GO:2000241 | regulation of reproductive process | 18/1829 | 103/10880 | 0.468996602666871 | 0.88416627679107 | 0.816734228124489 | NUPR1/RAD1/STK35/ADA/DHX37/SERPINF1/SNAI1/CA | 18 | FALSE | FALSE |
| robust_down | BP | GO:0030705 | cytoskeleton-dependent intracellular transport | 29/1829 | 168/10880 | 0.469731450153651 | 0.88416627679107 | 0.816734228124489 | ARHGAP21/WDR19/SSNA1/TMEM201/SYBU/AP3S2/MY[illegible] | 29 | FALSE | FALSE |
| robust_down | BP | GO:0002260 | lymphocyte homeostasis | 10/1829 | 56/10880 | 0.471906977942785 | 0.88416627679107 | 0.816734228124489 | ADA/BCL10/TSC22D3/PKN1/BBIP1/SOS1/SPNS2/DOCK1 | 10 | FALSE | FALSE |
| robust_down | BP | GO:0070059 | intrinsic apoptotic signaling pathway in response to end | 10/1829 | 56/10880 | 0.471906977942785 | 0.88416627679107 | 0.816734228124489 | ATF4/BAG6/SIRT1/MAP3K5/NCK1/NCK2/CREB3/CEBPB/ | 10 | FALSE | FALSE |
| robust_down | BP | GO:0001829 | trophectodermal cell differentiation | 3/1829 | 15/10880 | 0.47395680381673 | 0.88416627679107 | 0.816734228124489 | ADA/JUNB/SP3 | 3 | FALSE | FALSE |
| robust_down | BP | GO:0001964 | startle response | 3/1829 | 15/10880 | 0.47395680381673 | 0.88416627679107 | 0.816734228124489 | DVL1/MECP2/NPR2 | 3 | FALSE | FALSE |
| robust_down | BP | GO:0002888 | positive regulation of myeloid leukocyte mediated immu | 3/1829 | 15/10880 | 0.47395680381673 | 0.88416627679107 | 0.816734228124489 | C3/TICAM1/MAVS | 3 | FALSE | FALSE |
| robust_down | BP | GO:0006577 | amino-acid betaine metabolic process | 3/1829 | 15/10880 | 0.47395680381673 | 0.88416627679107 | 0.816734228124489 | CHDH/SHMT1/CPT1A | 3 | FALSE | FALSE |
| robust_down | BP | GO:0006857 | oligopeptide transport | 3/1829 | 15/10880 | 0.47395680381673 | 0.88416627679107 | 0.816734228124489 | MGST1/MFSD1/ABCC4 | 3 | FALSE | FALSE |
| robust_down | BP | GO:0006953 | acute-phase response | 3/1829 | 15/10880 | 0.47395680381673 | 0.88416627679107 | 0.816734228124489 | CEBPB/F8/PTGER3 | 3 | FALSE | FALSE |
| robust_down | BP | GO:0008210 | estrogen metabolic process | 3/1829 | 15/10880 | 0.47395680381673 | 0.88416627679107 | 0.816734228124489 | HSD17B4/PDGFRA/HSD17B11 | 3 | FALSE | FALSE |
| robust_down | BP | GO:0009310 | amine catabolic process | 3/1829 | 15/10880 | 0.47395680381673 | 0.88416627679107 | 0.816734228124489 | CHDH/PDE1B/SAT1 | 3 | FALSE | FALSE |
| robust_down | BP | GO:0010447 | response to acidic pH | 3/1829 | 15/10880 | 0.47395680381673 | 0.88416627679107 | 0.816734228124489 | SERPINF1/GPR4/GNAQ | 3 | FALSE | FALSE |
| robust_down | BP | GO:0010763 | positive regulation of fibroblast migration | 3/1829 | 15/10880 | 0.47395680381673 | 0.88416627679107 | 0.816734228124489 | AKAP12/PTK2/PRKCE | 3 | FALSE | FALSE |
| robust_down | BP | GO:0019228 | neuronal action potential | 3/1829 | 15/10880 | 0.47395680381673 | 0.88416627679107 | 0.816734228124489 | NPR2/GPRIN3/FMR1 | 3 | FALSE | FALSE |
| robust_down | BP | GO:0021533 | cell differentiation in hindbrain | 3/1829 | 15/10880 | 0.47395680381673 | 0.88416627679107 | 0.816734228124489 | GATA2/RORA/CBLN1 | 3 | FALSE | FALSE |
| robust_down | BP | GO:0021542 | dentate gyrus development | 3/1829 | 15/10880 | 0.47395680381673 | 0.88416627679107 | 0.816734228124489 | FXR2/LARGE1/VPS13B | 3 | FALSE | FALSE |
| robust_down | BP | GO:0021544 | subpallium development | 3/1829 | 15/10880 | 0.47395680381673 | 0.88416627679107 | 0.816734228124489 | SECISBP2/OGDH/ALDH1A3 | 3 | FALSE | FALSE |
| robust_down | BP | GO:0032926 | negative regulation of activin receptor signaling pathway | 3/1829 | 15/10880 | 0.47395680381673 | 0.88416627679107 | 0.816734228124489 | SKI/LEMD3/NCLN | 3 | FALSE | FALSE |
| robust_down | BP | GO:0032933 | SREBP signaling pathway | 3/1829 | 15/10880 | 0.47395680381673 | 0.88416627679107 | 0.816734228124489 | SREBF1/EIF2A/ZBTB7B | 3 | FALSE | FALSE |
| robust_down | BP | GO:0033762 | response to glucagon | 3/1829 | 15/10880 | 0.47395680381673 | 0.88416627679107 | 0.816734228124489 | SREBF1/FUT1/ABCB1 | 3 | FALSE | FALSE |
| robust_down | BP | GO:0034112 | positive regulation of homotypic cell-cell adhesion | 3/1829 | 15/10880 | 0.47395680381673 | 0.88416627679107 | 0.816734228124489 | MMRN1/PLPP3/PLAUR | 3 | FALSE | FALSE |
| robust_down | BP | GO:0034162 | toll-like receptor 9 signaling pathway | 3/1829 | 15/10880 | 0.47395680381673 | 0.88416627679107 | 0.816734228124489 | PTPRS/TNIP2/IRAK1 | 3 | FALSE | FALSE |
| robust_down | BP | GO:0035269 | protein O-linked glycosylation via mannose | 3/1829 | 15/10880 | 0.47395680381673 | 0.88416627679107 | 0.816734228124489 | TMTC2/LARGE1/TMTC1 | 3 | FALSE | FALSE |
| robust_down | BP | GO:0035791 | platelet-derived growth factor receptor-beta signaling | 3/1829 | 15/10880 | 0.47395680381673 | 0.88416627679107 | 0.816734228124489 | PDGFRB/PTPN12/PDGFB | 3 | FALSE | FALSE |
| robust_down | BP | GO:0036342 | post-anal tail morphogenesis | 3/1829 | 15/10880 | 0.47395680381673 | 0.88416627679107 | 0.816734228124489 | EPHA2/NPR2/PALB2 | 3 | FALSE | FALSE |
| robust_down | BP | GO:0042634 | regulation of hair cycle | 3/1829 | 15/10880 | 0.47395680381673 | 0.88416627679107 | 0.816734228124489 | TSKU/SMAD4/PER1 | 3 | FALSE | FALSE |
| robust_down | BP | GO:0043171 | peptide catabolic process | 3/1829 | 15/10880 | 0.47395680381673 | 0.88416627679107 | 0.816734228124489 | CTSH/ECE1/TPP1 | 3 | FALSE | FALSE |
| robust_down | BP | GO:0043501 | skeletal muscle adaptation | 3/1829 | 15/10880 | 0.47395680381673 | 0.88416627679107 | 0.816734228124489 | PPP3CA/GTF2IRD1/ATP2A2 | 3 | FALSE | FALSE |
| robust_down | BP | GO:0044321 | response to leptin | 3/1829 | 15/10880 | 0.47395680381673 | 0.88416627679107 | 0.816734228124489 | PID1/SIRT1/NR1D1 | 3 | FALSE | FALSE |
| robust_down | BP | GO:0046597 | host-mediated suppression of symbiont invasion | 3/1829 | 15/10880 | 0.47395680381673 | 0.88416627679107 | 0.816734228124489 | GSN/IFITM2/FCN3 | 3 | FALSE | FALSE |
| robust_down | BP | GO:0048311 | mitochondrion distribution | 3/1829 | 15/10880 | 0.47395680381673 | 0.88416627679107 | 0.816734228124489 | CLUH/PKD1/MEF2A | 3 | FALSE | FALSE |
| robust_down | BP | GO:0051152 | positive regulation of smooth muscle cell differentiation | 3/1829 | 15/10880 | 0.47395680381673 | 0.88416627679107 | 0.816734228124489 | SIRT1/ENG/CTH | 3 | FALSE | FALSE |
| robust_down | BP | GO:0060571 | morphogenesis of an epithelial fold | 3/1829 | 15/10880 | 0.47395680381673 | 0.88416627679107 | 0.816734228124489 | EGFR/CECR2/RDH10 | 3 | FALSE | FALSE |
| robust_down | BP | GO:0061042 | vascular wound healing | 3/1829 | 15/10880 | 0.47395680381673 | 0.88416627679107 | 0.816734228124489 | GATA2/NPR2/XBP1 | 3 | FALSE | FALSE |
| robust_down | BP | GO:0061158 | 3'-UTR-mediated mRNA destabilization | 3/1829 | 15/10880 | 0.47395680381673 | 0.88416627679107 | 0.816734228124489 | ZFP36L2/ZC3H12A/ZFP36 | 3 | FALSE | FALSE |
| robust_down | BP | GO:0070431 | nucleotide-binding oligomerization domain containing 2 | 3/1829 | 15/10880 | 0.47395680381673 | 0.88416627679107 | 0.816734228124489 | RELA/TLR4/NFKBIA | 3 | FALSE | FALSE |
| robust_down | BP | GO:0071243 | cellular response to arsenic-containing substance | 3/1829 | 15/10880 | 0.47395680381673 | 0.88416627679107 | 0.816734228124489 | MKNK2/ZC3H12A/DAXX | 3 | FALSE | FALSE |
| robust_down | BP | GO:0071340 | skeletal muscle acetylcholine-gated channel clustering | 3/1829 | 15/10880 | 0.47395680381673 | 0.88416627679107 | 0.816734228124489 | MUSK/DVL1/RAC1 | 3 | FALSE | FALSE |
| robust_down | BP | GO:0071397 | cellular response to cholesterol | 3/1829 | 15/10880 | 0.47395680381673 | 0.88416627679107 | 0.816734228124489 | PTCH1/ABCA1/NFE2L1 | 3 | FALSE | FALSE |
| robust_down | BP | GO:0071501 | cellular response to sterol depletion | 3/1829 | 15/10880 | 0.47395680381673 | 0.88416627679107 | 0.816734228124489 | SREBF1/EIF2A/ZBTB7B | 3 | FALSE | FALSE |
| robust_down | BP | GO:0072578 | neurotransmitter-gated ion channel clustering | 3/1829 | 15/10880 | 0.47395680381673 | 0.88416627679107 | 0.816734228124489 | NLGN2/SHISA6/ZDHHC2 | 3 | FALSE | FALSE |
| robust_down | BP | GO:0090208 | positive regulation of triglyceride metabolic process | 3/1829 | 15/10880 | 0.47395680381673 | 0.88416627679107 | 0.816734228124489 | SREBF1/FUT1/LDLR | 3 | FALSE | FALSE |
| robust_down | BP | GO:0097091 | synaptic vesicle clustering | 3/1829 | 15/10880 | 0.47395680381673 | 0.88416627679107 | 0.816734228124489 | NLGN2/SYN2/SYN1 | 3 | FALSE | FALSE |
| robust_down | BP | GO:0098935 | dendritic transport | 3/1829 | 15/10880 | 0.47395680381673 | 0.88416627679107 | 0.816734228124489 | FLOT2/HNRNPU/KIF5C | 3 | FALSE | FALSE |
| robust_down | BP | GO:0110096 | cellular response to aldehyde | 3/1829 | 15/10880 | 0.47395680381673 | 0.88416627679107 | 0.816734228124489 | HCN2/SGK1/RDH11 | 3 | FALSE | FALSE |
| robust_down | BP | GO:1901142 | insulin metabolic process | 3/1829 | 15/10880 | 0.47395680381673 | 0.88416627679107 | 0.816734228124489 | NLGN2/JAGN1/ERO1B | 3 | FALSE | FALSE |
| robust_down | BP | GO:1903265 | positive regulation of tumor necrosis factor-mediated s | 3/1829 | 15/10880 | 0.47395680381673 | 0.88416627679107 | 0.816734228124489 | RIPK1/NRDC/ADAM17 | 3 | FALSE | FALSE |
| robust_down | BP | GO:1904754 | positive regulation of vascular associated smooth muscle | 3/1829 | 15/10880 | 0.47395680381673 | 0.88416627679107 | 0.816734228124489 | ADAMTS1/XBP1/PDGFB | 3 | FALSE | FALSE |
| robust_down | BP | GO:0045638 | negative regulation of myeloid cell differentiation | 11/1829 | 62/10880 | 0.474488650066058 | 0.88416627679107 | 0.816734228124489 | GATA2/KLF13/RARA/MAFB/PRDM16/ZFP36/TLR4/HSPA[illegible] | 11 | FALSE | FALSE |
| robust_down | BP | GO:0060349 | bone morphogenesis | 11/1829 | 62/10880 | 0.474488650066058 | 0.88416627679107 | 0.816734228124489 | SKI/RARA/TSKU/TGFBR2/FOXN3/MSX1/MMP14/NPR2/[illegible] | 11 | FALSE | FALSE |
| robust_down | BP | GO:1901222 | regulation of non-canonical NF-kappaB signal transducti | 11/1829 | 62/10880 | 0.474488650066058 | 0.88416627679107 | 0.816734228124489 | RELA/SASH1/BIRC2/RIPK1/EDA/BCL3/ZC3H12A/LITAF/I | 11 | FALSE | FALSE |
| robust_down | BP | GO:1903050 | regulation of proteolysis involved in protein catabolic pr | 35/1829 | 204/10880 | 0.476425832536511 | 0.88416627679107 | 0.816734228124489 | NUPR1/RACK1/KEAP1/DVL1/UBXN1/RPL5/BAG6/ZER1/S | 35 | FALSE | FALSE |
| robust_down | BP | GO:0030258 | lipid modification | 23/1829 | 133/10880 | 0.476734334206392 | 0.88416627679107 | 0.816734228124489 | IRS1/IRS2/HSD17B4/ACACB/SGPP2/APOD/ACADVL/PL | 23 | FALSE | FALSE |
| robust_down | BP | GO:0007091 | metaphase/anaphase transition of mitotic cell cycle | 12/1829 | 68/10880 | 0.476774669163459 | 0.88416627679107 | 0.816734228124489 | ZW10/CDK5RAP2/DUSP1/ANAPC5/ACTB/MAD2L2/NSM[illegible] | 12 | FALSE | FALSE |

| set | ONTOLOGY | ID | Description | GeneRatio | BgRatio | pvalue | p.adjust | qvalue | geneID | Count | contains_NPPA | contains_NPPB |
|---|---|---|---|---|---|---|---|---|---|---|---|---|
| robust_down | BP | GO:0001911 | negative regulation of leukocyte mediated cytotoxicity | 4/1829 | 21/10880 | 0.480365737423055 | 0.88416627679107 | 0.816734228124489 | ARRB2/SERPINB9/NECTIN2/NCKAP1L | 4 | FALSE | FALSE |
| robust_down | BP | GO:0002097 | tRNA wobble base modification | 4/1829 | 21/10880 | 0.480365737423055 | 0.88416627679107 | 0.816734228124489 | KTI12/MTO1/ALKBH1/QTRT2 | 4 | FALSE | FALSE |
| robust_down | BP | GO:0003416 | endochondral bone growth | 4/1829 | 21/10880 | 0.480365737423055 | 0.88416627679107 | 0.816734228124489 | RARA/TSKU/TGFBR2/NPR2 | 4 | FALSE | FALSE |
| robust_down | BP | GO:0006024 | glycosaminoglycan biosynthetic process | 4/1829 | 21/10880 | 0.480365737423055 | 0.88416627679107 | 0.816734228124489 | HS3ST3B1/PDGFB/HAS2/AP2A1 | 4 | FALSE | FALSE |
| robust_down | BP | GO:0007212 | G protein-coupled dopamine receptor signaling pathway | 4/1829 | 21/10880 | 0.480365737423055 | 0.88416627679107 | 0.816734228124489 | PALM/SLC1A1/GNA11/FLNA | 4 | FALSE | FALSE |
| robust_down | BP | GO:0010460 | positive regulation of heart rate | 4/1829 | 21/10880 | 0.480365737423055 | 0.88416627679107 | 0.816734228124489 | ADA/SLC1A1/ATP2A2/RYR2 | 4 | FALSE | FALSE |
| robust_down | BP | GO:0021988 | olfactory lobe development | 4/1829 | 21/10880 | 0.480365737423055 | 0.88416627679107 | 0.816734228124489 | SKI/RAC1/FUT1/OGDH | 4 | FALSE | FALSE |
| robust_down | BP | GO:0030261 | chromosome condensation | 4/1829 | 21/10880 | 0.480365737423055 | 0.88416627679107 | 0.816734228124489 | AKAP8/MCPH1/BAZ1B/NCAPD3 | 4 | FALSE | FALSE |
| robust_down | BP | GO:0031664 | regulation of lipopolysaccharide-mediated signaling pat | 4/1829 | 21/10880 | 0.480365737423055 | 0.88416627679107 | 0.816734228124489 | SASH1/CD55/CD14/CD36 | 4 | FALSE | FALSE |
| robust_down | BP | GO:0032925 | regulation of activin receptor signaling pathway | 4/1829 | 21/10880 | 0.480365737423055 | 0.88416627679107 | 0.816734228124489 | SKI/LEMD3/ACVR1B/NCLN | 4 | FALSE | FALSE |
| robust_down | BP | GO:0034616 | response to laminar fluid shear stress | 4/1829 | 21/10880 | 0.480365737423055 | 0.88416627679107 | 0.816734228124489 | KLF4/ABCA1/PDPK1/XBP1 | 4 | FALSE | FALSE |
| robust_down | BP | GO:0043555 | regulation of translation in response to stress | 4/1829 | 21/10880 | 0.480365737423055 | 0.88416627679107 | 0.816734228124489 | NPM1/NCK1/NCK2/EIF2AK4 | 4 | FALSE | FALSE |
| robust_down | BP | GO:0048015 | phosphatidylinositol-mediated signaling | 4/1829 | 21/10880 | 0.480365737423055 | 0.88416627679107 | 0.816734228124489 | PI4KB/PIK3CB/PLCB3/PLCL2 | 4 | FALSE | FALSE |
| robust_down | BP | GO:0048499 | synaptic vesicle membrane organization | 4/1829 | 21/10880 | 0.480365737423055 | 0.88416627679107 | 0.816734228124489 | DOC2B/RPH3AL/SYT7/SYNGR2 | 4 | FALSE | FALSE |
| robust_down | BP | GO:0060351 | cartilage development involved in endochondral bone | 4/1829 | 21/10880 | 0.480365737423055 | 0.88416627679107 | 0.816734228124489 | RARA/TSKU/TGFBR2/NPR2 | 4 | FALSE | FALSE |
| robust_down | BP | GO:0061620 | glycolytic process through glucose-6-phosphate | 4/1829 | 21/10880 | 0.480365737423055 | 0.88416627679107 | 0.816734228124489 | ENO1/FOXK2/FOXK1/GALK1 | 4 | FALSE | FALSE |
| robust_down | BP | GO:0002062 | chondrocyte differentiation | 14/1829 | 80/10880 | 0.48068043768794 | 0.88416627679107 | 0.816734228124489 | PTH1R/BMP2/ZNF219/TSKU/SOX5/RFLNB/TGFBR2/ACV | 14 | FALSE | FALSE |
| robust_down | BP | GO:0007610 | behavior | 69/1829 | 406/10880 | 0.481062373050745 | 0.88416627679107 | 0.816734228124489 | CLSTN2/NEGR1/MUSK/ZNF385A/EGFR/EPS8/NLGN2/OX | 69 | FALSE | FALSE |
| robust_down | BP | GO:0050868 | negative regulation of T cell activation | 15/1829 | 86/10880 | 0.482376558231998 | 0.88416627679107 | 0.816734228124489 | LRRC32/ANXA1/VSIR/ZC3H12A/DLG5/SLC4A2/CBLB/PLA | 15 | FALSE | FALSE |
| robust_down | BP | GO:0002758 | innate immune response-activating signaling pathway | 42/1829 | 246/10880 | 0.482696218906394 | 0.88416627679107 | 0.816734228124489 | PEPD/RELA/PTPRS/CREBBP/BIRC2/GPATCH3/EP300/UF | 42 | FALSE | FALSE |
| robust_down | BP | GO:0050769 | positive regulation of neurogenesis | 29/1829 | 169/10880 | 0.483664115788589 | 0.88416627679107 | 0.816734228124489 | RELA/KDM1A/PLXNB1/HES1/PARP6/BAIAP2/TNFRSF1B/ | 29 | FALSE | FALSE |
| robust_down | BP | GO:0038061 | non-canonical NF-kappaB signal transduction | 16/1829 | 92/10880 | 0.483937841575729 | 0.88416627679107 | 0.816734228124489 | RELA/SASH1/BIRC2/BIRC3/RIPK1/EDA/BCL3/BCL10/ZC3 | 16 | FALSE | FALSE |
| robust_down | BP | GO:0097237 | cellular response to toxic substance | 16/1829 | 92/10880 | 0.483937841575729 | 0.88416627679107 | 0.816734228124489 | AIFM2/PTPN13/FBLN5/UBIAD1/TPO/MGST1/TXNRD3/SL | 16 | FALSE | FALSE |
| robust_down | BP | GO:0001894 | tissue homeostasis | 30/1829 | 175/10880 | 0.484653607618328 | 0.88416627679107 | 0.816734228124489 | GATA2/PTH1R/CSF1/WNK3/NFKBIZ/DRAM2/RAC1/SLC1 | 30 | FALSE | FALSE |
| robust_down | BP | GO:0045927 | positive regulation of growth | 30/1829 | 175/10880 | 0.484653607618328 | 0.88416627679107 | 0.816734228124489 | EGFR/CPNE8/NACA/ACACB/CSF1/TGFBR3/SHTN1/IST1/ | 30 | FALSE | FALSE |
| robust_down | BP | GO:0060249 | anatomical structure homeostasis | 30/1829 | 175/10880 | 0.484653607618328 | 0.88416627679107 | 0.816734228124489 | GATA2/PTH1R/CSF1/WNK3/NFKBIZ/DRAM2/RAC1/SLC1 | 30 | FALSE | FALSE |
| robust_down | BP | GO:0001569 | branching involved in blood vessel morphogenesis | 5/1829 | 27/10880 | 0.484657764079269 | 0.88416627679107 | 0.816734228124489 | FKBPL/NFATC4/TGFBR2/ENG/GNA13 | 5 | FALSE | FALSE |
| robust_down | BP | GO:0006221 | pyrimidine nucleotide biosynthetic process | 5/1829 | 27/10880 | 0.484657764079269 | 0.88416627679107 | 0.816734228124489 | SLC4A7/SHMT1/CMPK1/UCK1/AK9 | 5 | FALSE | FALSE |
| robust_down | BP | GO:0006688 | glycosphingolipid biosynthetic process | 5/1829 | 27/10880 | 0.484657764079269 | 0.88416627679107 | 0.816734228124489 | ST6GALNAC3/FUT1/B4GALT3/LARGE1/TM9SF2 | 5 | FALSE | FALSE |
| robust_down | BP | GO:0006779 | porphyrin-containing compound biosynthetic process | 5/1829 | 27/10880 | 0.484657764079269 | 0.88416627679107 | 0.816734228124489 | ABCB7/HMBS/NFE2L1/SLC11A2/ALAS1 | 5 | FALSE | FALSE |
| robust_down | BP | GO:0018107 | peptidyl-threonine phosphorylation | 5/1829 | 27/10880 | 0.484657764079269 | 0.88416627679107 | 0.816734228124489 | WNK3/PRKCD/PARD3/ACVR1B/HIPK3 | 5 | FALSE | FALSE |
| robust_down | BP | GO:0018210 | peptidyl-threonine modification | 5/1829 | 27/10880 | 0.484657764079269 | 0.88416627679107 | 0.816734228124489 | WNK3/PRKCD/PARD3/ACVR1B/HIPK3 | 5 | FALSE | FALSE |
| robust_down | BP | GO:0030970 | retrograde protein transport, ER to cytosol | 5/1829 | 27/10880 | 0.484657764079269 | 0.88416627679107 | 0.816734228124489 | AUP1/UFD1/HM13/EDEM2/BCAP31 | 5 | FALSE | FALSE |
| robust_down | BP | GO:0033014 | tetrapyrrole biosynthetic process | 5/1829 | 27/10880 | 0.484657764079269 | 0.88416627679107 | 0.816734228124489 | ABCB7/HMBS/NFE2L1/SLC11A2/ALAS1 | 5 | FALSE | FALSE |
| robust_down | BP | GO:0042554 | superoxide anion generation | 5/1829 | 27/10880 | 0.484657764079269 | 0.88416627679107 | 0.816734228124489 | RAC1/PRKCD/NOX4/PRKCE/CYBB | 5 | FALSE | FALSE |
| robust_down | BP | GO:0045070 | positive regulation of viral genome replication | 5/1829 | 27/10880 | 0.484657764079269 | 0.88416627679107 | 0.816734228124489 | TMEM39A/PPIA/PABPC1/NR5A2/RAD23A | 5 | FALSE | FALSE |
| robust_down | BP | GO:0070972 | protein localization to endoplasmic reticulum | 5/1829 | 27/10880 | 0.484657764079269 | 0.88416627679107 | 0.816734228124489 | NACA/MIA3/YWHAE/SEC16A/BCAP31 | 5 | FALSE | FALSE |
| robust_down | BP | GO:0090169 | regulation of spindle assembly | 5/1829 | 27/10880 | 0.484657764079269 | 0.88416627679107 | 0.816734228124489 | GPSM2/HNRNPU/CHMP3/RCC1/DYNC1H1 | 5 | FALSE | FALSE |
| robust_down | BP | GO:0140353 | lipid export from cell | 5/1829 | 27/10880 | 0.484657764079269 | 0.88416627679107 | 0.816734228124489 | AGTR1/SURF4/ABCC4/KDM5B/SELENOM | 5 | FALSE | FALSE |
| robust_down | BP | GO:1903513 | endoplasmic reticulum to cytosol transport | 5/1829 | 27/10880 | 0.484657764079269 | 0.88416627679107 | 0.816734228124489 | AUP1/UFD1/HM13/EDEM2/BCAP31 | 5 | FALSE | FALSE |
| robust_down | BP | GO:2000648 | positive regulation of stem cell proliferation | 5/1829 | 27/10880 | 0.484657764079269 | 0.88416627679107 | 0.816734228124489 | KDM1A/PBX1/TBX3/HNRNPU/TGFBR1 | 5 | FALSE | FALSE |
| robust_down | BP | GO:0000018 | regulation of DNA recombination | 17/1829 | 98/10880 | 0.48538425528313 | 0.88416627679107 | 0.816734228124489 | STAT6/KDM1A/CREBBP/MSH6/EPC1/RIF1/TRRAP/ACTB/ | 17 | FALSE | FALSE |
| robust_down | BP | GO:0007043 | cell-cell junction assembly | 17/1829 | 98/10880 | 0.48538425528313 | 0.88416627679107 | 0.816734228124489 | JUP/PKP4/SNAI1/CDH19/RAC1/ACVRL1/EPHA2/RPS6/E | 17 | FALSE | FALSE |
| robust_down | BP | GO:0072329 | monocarboxylic acid catabolic process | 17/1829 | 98/10880 | 0.48538425528313 | 0.88416627679107 | 0.816734228124489 | IRS1/IRS2/LPIN2/HSD17B4/SLC27A4/ACACB/ACADVL/ | 17 | FALSE | FALSE |
| robust_down | BP | GO:0051648 | vesicle localization | 32/1829 | 187/10880 | 0.486523641794625 | 0.88416627679107 | 0.816734228124489 | CADPS2/NLGN2/MYO7A/UNC13B/MLPH/SYN2/SYN1/PR | 32 | FALSE | FALSE |
| robust_down | BP | GO:1902115 | regulation of organelle assembly | 33/1829 | 193/10880 | 0.487409531217183 | 0.88416627679107 | 0.816734228124489 | GSN/GPSM2/SNX30/NUPR1/PTPRS/LPAR1/CDK5RAP2/T | 33 | FALSE | FALSE |
| robust_down | BP | GO:0044786 | cell cycle DNA replication | 6/1829 | 33/10880 | 0.487854078550123 | 0.88416627679107 | 0.816734228124489 | WRN/POLA1/ZPR1/BCL6/INO80/E2F8 | 6 | FALSE | FALSE |
| robust_down | BP | GO:0046456 | icosanoid biosynthetic process | 6/1829 | 33/10880 | 0.487854078550123 | 0.88416627679107 | 0.816734228124489 | SIRT1/GGT5/ALOX5AP/AKR1C3/PLA2G5/FADS1 | 6 | FALSE | FALSE |
| robust_down | BP | GO:0061756 | leukocyte adhesion to vascular endothelial cell | 6/1829 | 33/10880 | 0.487854078550123 | 0.88416627679107 | 0.816734228124489 | KLF4/RELA/VCAM1/IRAK1/NFAT5/RHOA | 6 | FALSE | FALSE |
| robust_down | BP | GO:0086004 | regulation of cardiac muscle cell contraction | 6/1829 | 33/10880 | 0.487854078550123 | 0.88416627679107 | 0.816734228124489 | JUP/AKAP9/ATP2A2/DSG2/DSP/RYR2 | 6 | FALSE | FALSE |
| robust_down | BP | GO:0170038 | proteinogenic amino acid biosynthetic process | 6/1829 | 33/10880 | 0.487854078550123 | 0.88416627679107 | 0.816734228124489 | GLUL/SHMT1/GLUD1/MTHFR/GOT1/MTHFD1 | 6 | FALSE | FALSE |
| robust_down | BP | GO:1905508 | protein localization to microtubule organizing center | 6/1829 | 33/10880 | 0.487854078550123 | 0.88416627679107 | 0.816734228124489 | CEP250/MCPH1/RAB11A/PCM1/DCTN2/CEP350 | 6 | FALSE | FALSE |
| robust_down | BP | GO:0050792 | regulation of viral process | 19/1829 | 110/10880 | 0.48799330953954 | 0.88416627679107 | 0.816734228124489 | AXL/ILF3/TMEM39A/IFITM2/FURIN/ZFP36/FMR1/DHX9 | 19 | FALSE | FALSE |
| robust_down | BP | GO:0055007 | cardiac muscle cell differentiation | 19/1829 | 110/10880 | 0.48799330953954 | 0.88416627679107 | 0.816734228124489 | MAML1/PDGFRB/PDGFRA/BMP2/RARA/TBX3/MYH6/PL | 19 | FALSE | FALSE |
| robust_down | BP | GO:1903313 | positive regulation of mRNA metabolic process | 21/1829 | 122/10880 | 0.490299225741737 | 0.88416627679107 | 0.816734228124489 | ZFP36L2/TNKS1BP1/DIS3L2/CNOT10/YTHDF1/SAMD4B/ | 21 | FALSE | FALSE |
| robust_down | BP | GO:0000768 | syncytium formation by plasma membrane fusion | 7/1829 | 39/10880 | 0.490393036808022 | 0.88416627679107 | 0.816734228124489 | ADAMTS5/CD109/CACNA1H/NEO1/EHD2/CD9/PLEKHO1 | 7 | FALSE | FALSE |
| robust_down | BP | GO:0002762 | negative regulation of myeloid leukocyte differentiation | 7/1829 | 39/10880 | 0.490393036808022 | 0.88416627679107 | 0.816734228124489 | GATA2/RARA/MAFB/PRDM16/TLR4/FBN1/QKI | 7 | FALSE | FALSE |
| robust_down | BP | GO:0030203 | glycosaminoglycan metabolic process | 7/1829 | 39/10880 | 0.490393036808022 | 0.88416627679107 | 0.816734228124489 | LYVE1/HS3ST3B1/HYAL2/NAGLU/PDGFB/HAS2/AP2A1 | 7 | FALSE | FALSE |
| robust_down | BP | GO:0032527 | protein exit from endoplasmic reticulum | 7/1829 | 39/10880 | 0.490393036808022 | 0.88416627679107 | 0.816734228124489 | AUP1/UFD1/HM13/EDEM2/SEC16A/TM9SF4/BCAP31 | 7 | FALSE | FALSE |
| robust_down | BP | GO:0034113 | heterotypic cell-cell adhesion | 7/1829 | 39/10880 | 0.490393036808022 | 0.88416627679107 | 0.816734228124489 | KLF4/JUP/VCAM1/DSG2/MYADM/DSP/ITGA5 | 7 | FALSE | FALSE |
| robust_down | BP | GO:0043001 | Golgi to plasma membrane protein transport | 7/1829 | 39/10880 | 0.490393036808022 | 0.88416627679107 | 0.816734228124489 | RACK1/CNST/LPAR1/SYS1/RAB11A/SPTBN1/OPTN | 7 | FALSE | FALSE |
| robust_down | BP | GO:0045058 | T cell selection | 7/1829 | 39/10880 | 0.490393036808022 | 0.88416627679107 | 0.816734228124489 | BRD2/STAT6/EP300/NFATC3/BRD4/SOCS3/RHOA | 7 | FALSE | FALSE |

| set | ONTOLOGY | ID | Description | GeneRatio | BgRatio | pvalue | p.adjust | qvalue | geneID | Count | contains_NPPA | contains_NPPB |
|---|---|---|---|---|---|---|---|---|---|---|---|---|
| robust_down | BP | GO:0070979 | protein K11-linked ubiquitination | 7/1829 | 39/10880 | 0.490393036808022 | 0.88416627679107 | 0.816734228124489 | UBE2E3/ANAPC5/RNF26/ANAPC1/YWHAE/UBE2L3/ASB1 | 7 | FALSE | FALSE |
| robust_down | BP | GO:0071025 | RNA surveillance | 7/1829 | 39/10880 | 0.490393036808022 | 0.88416627679107 | 0.816734228124489 | INTS1/INTS6/EXOSC6/PELO/INTS12/GTPBP1/INTS8 | 7 | FALSE | FALSE |
| robust_down | BP | GO:0098534 | centriole assembly | 7/1829 | 39/10880 | 0.490393036808022 | 0.88416627679107 | 0.816734228124489 | CDK5RAP2/NPM1/CEP152/CDK2/POC1B/CEP76/CEP120 | 7 | FALSE | FALSE |
| robust_down | BP | GO:0140253 | cell-cell fusion | 7/1829 | 39/10880 | 0.490393036808022 | 0.88416627679107 | 0.816734228124489 | ADAMTS5/CD109/CACNA1H/NEO1/EHD2/CD9/PLEKHO1 | 7 | FALSE | FALSE |
| robust_down | BP | GO:2000107 | negative regulation of leukocyte apoptotic process | 7/1829 | 39/10880 | 0.490393036808022 | 0.88416627679107 | 0.816734228124489 | AXL/IRS2/ADA/BCL3/BCL10/TSC22D3/BCL6 | 7 | FALSE | FALSE |
| robust_down | BP | GO:0008361 | regulation of cell size | 23/1829 | 134/10880 | 0.492367557964224 | 0.88416627679107 | 0.816734228124489 | KDM1A/PTPRS/SHTN1/NPM1/RGMA/WNK3/DEPTOR/U[illegible] | 23 | FALSE | FALSE |
| robust_down | BP | GO:0006220 | pyrimidine nucleotide metabolic process | 8/1829 | 45/10880 | 0.492498635114909 | 0.88416627679107 | 0.816734228124489 | DPYD/SLC4A7/SHMT1/CMPK1/AK3/UCK1/AK9/MBD4 | 8 | FALSE | FALSE |
| robust_down | BP | GO:0030834 | regulation of actin filament depolymerization | 8/1829 | 45/10880 | 0.492498635114909 | 0.88416627679107 | 0.816734228124489 | GSN/EPS8/TMOD3/TMOD1/SPTBN1/TRIOBP/ADD1/FLII | 8 | FALSE | FALSE |
| robust_down | BP | GO:0050688 | regulation of defense response to virus | 8/1829 | 45/10880 | 0.492498635114909 | 0.88416627679107 | 0.816734228124489 | ZC3H12A/RNF26/DHX9/ITCH/RNF216/EIF2AK4/SELENO | 8 | FALSE | FALSE |
| robust_down | BP | GO:0060485 | mesenchyme development | 41/1829 | 241/10880 | 0.493578474312688 | 0.88416627679107 | 0.816734228124489 | SPRY2/VASN/KDM1A/ADAMTS5/HES1/ADAM15/LAMA5 | 41 | FALSE | FALSE |
| robust_down | BP | GO:0043488 | regulation of mRNA stability | 25/1829 | 146/10880 | 0.494245088054668 | 0.88416627679107 | 0.816734228124489 | ZFP36L2/TNKS1BP1/NPM1/DIS3L2/CNOT10/YTHDF1/SA | 25 | FALSE | FALSE |
| robust_down | BP | GO:0030101 | natural killer cell activation | 9/1829 | 51/10880 | 0.494299194604917 | 0.88416627679107 | 0.816734228124489 | AXL/PBX1/IL15RA/ELF4/EMP2/BAG6/IL18R1/SP3/TICAM | 9 | FALSE | FALSE |
| robust_down | BP | GO:0032608 | interferon-beta production | 9/1829 | 51/10880 | 0.494299194604917 | 0.88416627679107 | 0.816734228124489 | MORC3/PTPRS/POLR3C/DHX9/POLR3B/TLR4/RNF216/T | 9 | FALSE | FALSE |
| robust_down | BP | GO:0032648 | regulation of interferon-beta production | 9/1829 | 51/10880 | 0.494299194604917 | 0.88416627679107 | 0.816734228124489 | MORC3/PTPRS/POLR3C/DHX9/POLR3B/TLR4/RNF216/T | 9 | FALSE | FALSE |
| robust_down | BP | GO:0032602 | chemokine production | 10/1829 | 57/10880 | 0.495874436001548 | 0.88416627679107 | 0.816734228124489 | KLF4/APOD/EGR1/EPHA2/IL1RL1/TLR4/SELENOK/TICA | 10 | FALSE | FALSE |
| robust_down | BP | GO:0032642 | regulation of chemokine production | 10/1829 | 57/10880 | 0.495874436001548 | 0.88416627679107 | 0.816734228124489 | KLF4/APOD/EGR1/EPHA2/IL1RL1/TLR4/SELENOK/TICA | 10 | FALSE | FALSE |
| robust_down | BP | GO:0050886 | endocrine process | 10/1829 | 57/10880 | 0.495874436001548 | 0.88416627679107 | 0.816734228124489 | TBX3/AGTR1/RAB8B/PPARG/ECE1/SMAD4/ATP6AP2/K | 10 | FALSE | FALSE |
| robust_down | BP | GO:0007389 | pattern specification process | 46/1829 | 271/10880 | 0.49681212087079 | 0.88416627679107 | 0.816734228124489 | SOX18/WDR19/PTCH1/SKI/CTNNBIP1/HES1/C3/EP300/ | 46 | FALSE | FALSE |
| robust_down | BP | GO:0051298 | centrosome duplication | 11/1829 | 63/10880 | 0.497276982269698 | 0.88416627679107 | 0.816734228124489 | CDK5RAP2/NPM1/CEP152/SIRT1/CDK2/PKD2/POC1B/C | 11 | FALSE | FALSE |
| robust_down | BP | GO:0072666 | establishment of protein localization to vacuole | 11/1829 | 63/10880 | 0.497276982269698 | 0.88416627679107 | 0.816734228124489 | PTPN23/SNX16/HGS/VPS37C/PIK3R4/KCMF1/UBAP1/VP | 11 | FALSE | FALSE |
| robust_down | BP | GO:0072676 | lymphocyte migration | 11/1829 | 63/10880 | 0.497276982269698 | 0.88416627679107 | 0.816734228124489 | ICAM1/APOD/ABL2/PLEC/MIA3/IL27RA/SPNS2/CCL2/S | 11 | FALSE | FALSE |
| robust_down | BP | GO:0006303 | double-strand break repair via nonhomologous end joini | 12/1829 | 69/10880 | 0.498543244304071 | 0.88416627679107 | 0.816734228124489 | POLA1/ERCC6L2/EPC1/RIF1/RNF169/DCLRE1A/XRCC5/ | 12 | FALSE | FALSE |
| robust_down | BP | GO:0044784 | metaphase/anaphase transition of cell cycle | 12/1829 | 69/10880 | 0.498543244304071 | 0.88416627679107 | 0.816734228124489 | ZW10/CDK5RAP2/DUSP1/ANAPC5/ACTB/MAD2L2/NSM[illegible] | 12 | FALSE | FALSE |
| robust_down | BP | GO:0070167 | regulation of biomineral tissue development | 12/1829 | 69/10880 | 0.498543244304071 | 0.88416627679107 | 0.816734228124489 | RXRA/ATF4/BMP2/RFLNB/SMAD3/OSR1/SLC4A2/FAM20 | 12 | FALSE | FALSE |
| robust_down | BP | GO:0001843 | neural tube closure | 13/1829 | 75/10880 | 0.499699382209994 | 0.88416627679107 | 0.816734228124489 | BRD2/PTCH1/SKI/CECR2/RGMA/RARA/BCL10/IFT122/M | 13 | FALSE | FALSE |
| robust_down | BP | GO:0044344 | cellular response to fibroblast growth factor stimulus | 13/1829 | 75/10880 | 0.499699382209994 | 0.88416627679107 | 0.816734228124489 | ZFP36L2/SPRY2/NR4A1/HYAL2/ZFP36/RHOD/SOS1/EGR | 13 | FALSE | FALSE |
| robust_down | BP | GO:0060606 | tube closure | 13/1829 | 75/10880 | 0.499699382209994 | 0.88416627679107 | 0.816734228124489 | BRD2/PTCH1/SKI/CECR2/RGMA/RARA/BCL10/IFT122/M | 13 | FALSE | FALSE |
| robust_down | BP | GO:0002705 | positive regulation of leukocyte mediated immunity | 14/1829 | 81/10880 | 0.500764779097244 | 0.88416627679107 | 0.816734228124489 | STAT6/MALT1/C3/CD55/RIF1/AZGP1/MAD2L2/IL1R1/EX | 14 | FALSE | FALSE |
| robust_down | BP | GO:0007601 | visual perception | 14/1829 | 81/10880 | 0.500764779097244 | 0.88416627679107 | 0.816734228124489 | TIMP3/MYO7A/EPAS1/CEP250/DRAM2/BBS7/RGS9BP/C | 14 | FALSE | FALSE |
| robust_down | BP | GO:0050953 | sensory perception of light stimulus | 14/1829 | 81/10880 | 0.500764779097244 | 0.88416627679107 | 0.816734228124489 | TIMP3/MYO7A/EPAS1/CEP250/DRAM2/BBS7/RGS9BP/C | 14 | FALSE | FALSE |
| robust_down | BP | GO:0007032 | endosome organization | 15/1829 | 87/10880 | 0.501754170053797 | 0.88416627679107 | 0.816734228124489 | TOM1/ATP6V0A1/RAB22A/HGS/VPS37C/IST1/UBAP1/RN | 15 | FALSE | FALSE |
| robust_down | BP | GO:0098813 | nuclear chromosome segregation | 36/1829 | 212/10880 | 0.502354785093031 | 0.88416627679107 | 0.816734228124489 | STAG1/ZW10/STAG2/CDK5RAP2/DIS3L2/DUSP1/BAG6/ | 36 | FALSE | FALSE |
| robust_down | BP | GO:0007052 | mitotic spindle organization | 17/1829 | 99/10880 | 0.503548337273538 | 0.88416627679107 | 0.816734228124489 | GPSM2/STAG1/STAG2/TACC1/SUN2/PCNT/SMC3/TUBG | 17 | FALSE | FALSE |
| robust_down | BP | GO:0098771 | inorganic ion homeostasis | 59/1829 | 349/10880 | 0.503796420101601 | 0.88416627679107 | 0.816734228124489 | SCARA5/PTH1R/TMTC2/MCOLN1/ATF4/ANKRD9/STEAP4 | 59 | FALSE | FALSE |
| robust_down | BP | GO:1901293 | nucleoside phosphate biosynthetic process | 42/1829 | 248/10880 | 0.505789063502716 | 0.88416627679107 | 0.816734228124489 | PID1/COASY/ACACB/ADA/RFK/ACSL1/ENO1/UAP1/GFP | 42 | FALSE | FALSE |
| robust_down | BP | GO:0031346 | positive regulation of cell projection organization | 48/1829 | 284/10880 | 0.508795595326879 | 0.88416627679107 | 0.816734228124489 | NEGR1/WASF2/PALM/KDM1A/EPS8/CDC42EP2/CYFIP1/ | 48 | FALSE | FALSE |
| robust_down | BP | GO:0045089 | positive regulation of innate immune response | 50/1829 | 296/10880 | 0.509723313969518 | 0.88416627679107 | 0.816734228124489 | PEPD/RELA/PTPRS/CREBBP/BIRC2/GPATCH3/EP300/UF | 50 | FALSE | FALSE |
| robust_down | BP | GO:0060491 | regulation of cell projection assembly | 27/1829 | 159/10880 | 0.510311783283406 | 0.88416627679107 | 0.816734228124489 | WASF2/PALM/EPS8/CDC42EP2/CYFIP1/ICAM1/LPAR1/R | 27 | FALSE | FALSE |
| robust_down | BP | GO:0031647 | regulation of protein stability | 53/1829 | 314/10880 | 0.511056098062228 | 0.88416627679107 | 0.816734228124489 | GSN/SREBF1/TMEM88/MORC3/LSS/ID1/CREBBP/CTSH/[illegible] | 53 | FALSE | FALSE |
| robust_down | BP | GO:0045859 | regulation of protein kinase activity | 29/1829 | 171/10880 | 0.511394348519979 | 0.88416627679107 | 0.816734228124489 | GPRC5A/SASH1/PDGFRB/NPM1/DEPTOR/HGS/DUSP1/Z[illegible] | 29 | FALSE | FALSE |
| robust_down | BP | GO:0050801 | monoatomic ion homeostasis | 68/1829 | 404/10880 | 0.516903079845581 | 0.88416627679107 | 0.816734228124489 | SCARA5/PTH1R/TMTC2/SLC9A7/ATP6V0A1/MCOLN1/AT | 68 | FALSE | FALSE |
| robust_down | BP | GO:0016180 | snRNA processing | 6/1829 | 34/10880 | 0.518861257497289 | 0.88416627679107 | 0.816734228124489 | INTS1/INTS6/EXOSC6/INTS12/METTL4/INTS8 | 6 | FALSE | FALSE |
| robust_down | BP | GO:0032728 | positive regulation of interferon-beta production | 6/1829 | 34/10880 | 0.518861257497289 | 0.88416627679107 | 0.816734228124489 | POLR3C/DHX9/POLR3B/TLR4/TICAM1/MAVS | 6 | FALSE | FALSE |
| robust_down | BP | GO:0032731 | positive regulation of interleukin-1 beta production | 6/1829 | 34/10880 | 0.518861257497289 | 0.88416627679107 | 0.816734228124489 | RELA/MALT1/EGR1/SMAD3/TLR4/CD36 | 6 | FALSE | FALSE |
| robust_down | BP | GO:0034389 | lipid droplet organization | 6/1829 | 34/10880 | 0.518861257497289 | 0.88416627679107 | 0.816734228124489 | NEGR1/AUP1/PLIN2/TBC1D20/FITM2/PPIA | 6 | FALSE | FALSE |
| robust_down | BP | GO:0035315 | hair cell differentiation | 6/1829 | 34/10880 | 0.518861257497289 | 0.88416627679107 | 0.816734228124489 | MYO7A/HES1/SLC4A7/RAC1/TRIOBP/RBPJ | 6 | FALSE | FALSE |
| robust_down | BP | GO:0042168 | heme metabolic process | 6/1829 | 34/10880 | 0.518861257497289 | 0.88416627679107 | 0.816734228124489 | ABCB7/HMBS/NFE2L1/SLC11A2/HMOX2/ALAS1 | 6 | FALSE | FALSE |
| robust_down | BP | GO:0043162 | ubiquitin-dependent protein catabolic process via the m | 6/1829 | 34/10880 | 0.518861257497289 | 0.88416627679107 | 0.816734228124489 | PTPN23/HGS/VPS37C/UBAP1/CHMP3/STAM2 | 6 | FALSE | FALSE |
| robust_down | BP | GO:0043457 | regulation of cellular respiration | 6/1829 | 34/10880 | 0.518861257497289 | 0.88416627679107 | 0.816734228124489 | NUPR1/TMEM135/PRDM16/SLC25A33/CISD1/RHOA | 6 | FALSE | FALSE |
| robust_down | BP | GO:0045773 | positive regulation of axon extension | 6/1829 | 34/10880 | 0.518861257497289 | 0.88416627679107 | 0.816734228124489 | SHTN1/NGF/GDI1/NTN1/ADNP/MEGF8 | 6 | FALSE | FALSE |
| robust_down | BP | GO:0045839 | negative regulation of mitotic nuclear division | 6/1829 | 34/10880 | 0.518861257497289 | 0.88416627679107 | 0.816734228124489 | ZW10/CDK5RAP2/DUSP1/MAD2L2/IK/SPC24 | 6 | FALSE | FALSE |
| robust_down | BP | GO:0051154 | negative regulation of striated muscle cell differentiatio | 6/1829 | 34/10880 | 0.518861257497289 | 0.88416627679107 | 0.816734228124489 | BMP2/MSX1/GSK3A/XBP1/G6PD/SMAD4 | 6 | FALSE | FALSE |
| robust_down | BP | GO:0051926 | negative regulation of calcium ion transport | 6/1829 | 34/10880 | 0.518861257497289 | 0.88416627679107 | 0.816734228124489 | HES1/PPP3CA/FMR1/YWHAE/INPP5K/SESTD1 | 6 | FALSE | FALSE |
| robust_down | BP | GO:0060236 | regulation of mitotic spindle organization | 6/1829 | 34/10880 | 0.518861257497289 | 0.88416627679107 | 0.816734228124489 | GPSM2/HNRNPU/CHMP3/PKD1/RCC1/DYNC1H1 | 6 | FALSE | FALSE |
| robust_down | BP | GO:0089718 | amino acid import across plasma membrane | 6/1829 | 34/10880 | 0.518861257497289 | 0.88416627679107 | 0.816734228124489 | SLC1A5/SLC1A1/CLN8/PSEN1/SLC7A8/SLC7A1 | 6 | FALSE | FALSE |
| robust_down | BP | GO:0043276 | anoikis | 5/1829 | 28/10880 | 0.518881909865827 | 0.88416627679107 | 0.816734228124489 | TLE1/PTRH2/BRMS1/PTK2/ITGA5 | 5 | FALSE | FALSE |
| robust_down | BP | GO:0045910 | negative regulation of DNA recombination | 5/1829 | 28/10880 | 0.518881909865827 | 0.88416627679107 | 0.816734228124489 | MSH6/RIF1/MAD2L2/TP53BP1/BCL6 | 5 | FALSE | FALSE |
| robust_down | BP | GO:0045922 | negative regulation of fatty acid metabolic process | 5/1829 | 28/10880 | 0.518881909865827 | 0.88416627679107 | 0.816734228124489 | ACACB/ACADVL/WDTC1/SIRT1/FMO2 | 5 | FALSE | FALSE |
| robust_down | BP | GO:0048663 | neuron fate commitment | 5/1829 | 28/10880 | 0.518881909865827 | 0.88416627679107 | 0.816734228124489 | GATA2/NFIA/SMAD4/TGFBR1/RBPJ | 5 | FALSE | FALSE |
| robust_down | BP | GO:0050982 | detection of mechanical stimulus | 5/1829 | 28/10880 | 0.518881909865827 | 0.88416627679107 | 0.816734228124489 | JUP/TMEM87A/PKD2/PTK2/PKD1 | 5 | FALSE | FALSE |
| robust_down | BP | GO:0061744 | motor behavior | 5/1829 | 28/10880 | 0.518881909865827 | 0.88416627679107 | 0.816734228124489 | SLC1A1/DPP4/NAGLU/VPS13A/VPS54 | 5 | FALSE | FALSE |
| robust_down | BP | GO:1902176 | negative regulation of oxidative stress-induced intrinsic | 5/1829 | 28/10880 | 0.518881909865827 | 0.88416627679107 | 0.816734228124489 | RACK1/ATF4/SIRT1/NONO/PPIA | 5 | FALSE | FALSE |

| set | ONTOLOGY | ID | Description | GeneRatio | BgRatio | pvalue | p.adjust | qvalue | geneID | Count | contains_NPPA | contains_NPPB |
|---|---|---|---|---|---|---|---|---|---|---|---|---|
| robust_down | BP | GO:1902745 | positive regulation of lamellipodium organization | 5/1829 | 28/10880 | 0.518881909865827 | 0.88416627679107 | 0.816734228124489 | WASF2/CYFIP1/RAC1/CORO1C/RREB1 | 5 | FALSE | FALSE |
| robust_down | BP | GO:0001655 | urogenital system development | 7/1829 | 40/10880 | 0.518949782634678 | 0.88416627679107 | 0.816734228124489 | GATA2/MMP2/PTCH1/PBX1/SERPINF1/RARA/OSR1 | 7 | FALSE | FALSE |
| robust_down | BP | GO:0006949 | syncytium formation | 7/1829 | 40/10880 | 0.518949782634678 | 0.88416627679107 | 0.816734228124489 | ADAMTS5/CD109/CACNA1H/NEO1/EHD2/CD9/PLEKHO1 | 7 | FALSE | FALSE |
| robust_down | BP | GO:0048286 | lung alveolus development | 7/1829 | 40/10880 | 0.518949782634678 | 0.88416627679107 | 0.816734228124489 | ASXL1/PHF14/HS6ST1/ADA/ERRFI1/FBN1/MAN2A1 | 7 | FALSE | FALSE |
| robust_down | BP | GO:0050853 | B cell receptor signaling pathway | 7/1829 | 40/10880 | 0.518949782634678 | 0.88416627679107 | 0.816734228124489 | NFKBIZ/SOS1/RFTN1/PLCL2/NFKBIA/NCKAP1L/CD38 | 7 | FALSE | FALSE |
| robust_down | BP | GO:0090114 | COPII-coated vesicle budding | 7/1829 | 40/10880 | 0.518949782634678 | 0.88416627679107 | 0.816734228124489 | PREB/SEC24C/TBC1D20/SEC23B/MIA3/SURF4/SEC16A | 7 | FALSE | FALSE |
| robust_down | BP | GO:0090303 | positive regulation of wound healing | 7/1829 | 40/10880 | 0.518949782634678 | 0.88416627679107 | 0.816734228124489 | THBD/ANXA1/PTK2/XBP1/PRKCE/RREB1/CD36 | 7 | FALSE | FALSE |
| robust_down | BP | GO:1902108 | regulation of mitochondrial membrane permeability invo | 7/1829 | 40/10880 | 0.518949782634678 | 0.88416627679107 | 0.816734228124489 | SLC25A4/BNIP3L/GSK3A/RHOT1/ACAA2/BNIP3/VDAC2 | 7 | FALSE | FALSE |
| robust_down | BP | GO:1905710 | positive regulation of membrane permeability | 7/1829 | 40/10880 | 0.518949782634678 | 0.88416627679107 | 0.816734228124489 | SLC25A4/BNIP3L/GSK3A/RHOT1/ACAA2/BNIP3/VDAC2 | 7 | FALSE | FALSE |
| robust_down | BP | GO:0002092 | positive regulation of receptor internalization | 4/1829 | 22/10880 | 0.51907938049453 | 0.88416627679107 | 0.816734228124489 | TBC1D5/FMR1/ARRB2/CD63 | 4 | FALSE | FALSE |
| robust_down | BP | GO:0003209 | cardiac atrium morphogenesis | 4/1829 | 22/10880 | 0.51907938049453 | 0.88416627679107 | 0.816734228124489 | BMP2/MYH6/ENG/SOS1 | 4 | FALSE | FALSE |
| robust_down | BP | GO:0006740 | NADPH regeneration | 4/1829 | 22/10880 | 0.51907938049453 | 0.88416627679107 | 0.816734228124489 | ACACB/PRPS2/TALDO1/G6PD | 4 | FALSE | FALSE |
| robust_down | BP | GO:0006829 | zinc ion transport | 4/1829 | 22/10880 | 0.51907938049453 | 0.88416627679107 | 0.816734228124489 | SLC1A1/SLC39A1/TRPM7/SLC11A2 | 4 | FALSE | FALSE |
| robust_down | BP | GO:0007140 | male meiotic nuclear division | 4/1829 | 22/10880 | 0.51907938049453 | 0.88416627679107 | 0.816734228124489 | FOXJ2/SLC2A8/UBR2/TDRD9 | 4 | FALSE | FALSE |
| robust_down | BP | GO:0016188 | synaptic vesicle maturation | 4/1829 | 22/10880 | 0.51907938049453 | 0.88416627679107 | 0.816734228124489 | ATP6V0A1/ZDHHC20/ATP6AP2/ZDHHC2 | 4 | FALSE | FALSE |
| robust_down | BP | GO:0016226 | iron-sulfur cluster assembly | 4/1829 | 22/10880 | 0.51907938049453 | 0.88416627679107 | 0.816734228124489 | ISCA1/LYRM4/ABCB7/HSPA9 | 4 | FALSE | FALSE |
| robust_down | BP | GO:0031163 | metallo-sulfur cluster assembly | 4/1829 | 22/10880 | 0.51907938049453 | 0.88416627679107 | 0.816734228124489 | ISCA1/LYRM4/ABCB7/HSPA9 | 4 | FALSE | FALSE |
| robust_down | BP | GO:0032607 | interferon-alpha production | 4/1829 | 22/10880 | 0.51907938049453 | 0.88416627679107 | 0.816734228124489 | PTPRS/DHX9/TLR4/MAVS | 4 | FALSE | FALSE |
| robust_down | BP | GO:0032647 | regulation of interferon-alpha production | 4/1829 | 22/10880 | 0.51907938049453 | 0.88416627679107 | 0.816734228124489 | PTPRS/DHX9/TLR4/MAVS | 4 | FALSE | FALSE |
| robust_down | BP | GO:0035883 | enteroendocrine cell differentiation | 4/1829 | 22/10880 | 0.51907938049453 | 0.88416627679107 | 0.816734228124489 | HES1/RHEB/PDPK1/GSK3A | 4 | FALSE | FALSE |
| robust_down | BP | GO:0036303 | lymph vessel morphogenesis | 4/1829 | 22/10880 | 0.51907938049453 | 0.88416627679107 | 0.816734228124489 | SOX18/ACVRL1/EPHA2/PKD1 | 4 | FALSE | FALSE |
| robust_down | BP | GO:0048048 | embryonic eye morphogenesis | 4/1829 | 22/10880 | 0.51907938049453 | 0.88416627679107 | 0.816734228124489 | MFAP5/SP3/FBN1/ALDH1A3 | 4 | FALSE | FALSE |
| robust_down | BP | GO:0051291 | protein heterooligomerization | 4/1829 | 22/10880 | 0.51907938049453 | 0.88416627679107 | 0.816734228124489 | PKD2/CD2AP/PKD1/FARSA | 4 | FALSE | FALSE |
| robust_down | BP | GO:0051602 | response to electrical stimulus | 4/1829 | 22/10880 | 0.51907938049453 | 0.88416627679107 | 0.816734228124489 | MMP2/PALM/AKAP12/AKAP9 | 4 | FALSE | FALSE |
| robust_down | BP | GO:0060155 | platelet dense granule organization | 4/1829 | 22/10880 | 0.51907938049453 | 0.88416627679107 | 0.816734228124489 | AP3S2/ABCA1/F2RL3/HPS1 | 4 | FALSE | FALSE |
| robust_down | BP | GO:0061037 | negative regulation of cartilage development | 4/1829 | 22/10880 | 0.51907938049453 | 0.88416627679107 | 0.816734228124489 | RARA/RFLNB/TGFBR1/NR5A2 | 4 | FALSE | FALSE |
| robust_down | BP | GO:0071577 | zinc ion transmembrane transport | 4/1829 | 22/10880 | 0.51907938049453 | 0.88416627679107 | 0.816734228124489 | SLC1A1/SLC39A1/TRPM7/SLC11A2 | 4 | FALSE | FALSE |
| robust_down | BP | GO:0090314 | positive regulation of protein targeting to membrane | 4/1829 | 22/10880 | 0.51907938049453 | 0.88416627679107 | 0.816734228124489 | TCAF1/STOM/MIEF1/KCNB1 | 4 | FALSE | FALSE |
| robust_down | BP | GO:0141162 | negative regulation of cAMP/PKA signal transduction | 4/1829 | 22/10880 | 0.51907938049453 | 0.88416627679107 | 0.816734228124489 | LPAR1/PDE1B/PDE4A/PRKAR2A | 4 | FALSE | FALSE |
| robust_down | BP | GO:1902751 | positive regulation of cell cycle G2/M phase transition | 4/1829 | 22/10880 | 0.51907938049453 | 0.88416627679107 | 0.816734228124489 | PBX1/NPM1/RAB11A/BRD4 | 4 | FALSE | FALSE |
| robust_down | BP | GO:0001961 | positive regulation of cytokine-mediated signaling path | 8/1829 | 46/10880 | 0.519108698439253 | 0.88416627679107 | 0.816734228124489 | AXL/RIPK1/CSF1/CREBRF/NRDC/IL1R1/MAVS/ADAM17 | 8 | FALSE | FALSE |
| robust_down | BP | GO:0006022 | aminoglycan metabolic process | 8/1829 | 46/10880 | 0.519108698439253 | 0.88416627679107 | 0.816734228124489 | B3GNT7/LYVE1/HS3ST3B1/HYAL2/NAGLU/PDGFB/HAS2/ | 8 | FALSE | FALSE |
| robust_down | BP | GO:0006334 | nucleosome assembly | 8/1829 | 46/10880 | 0.519108698439253 | 0.88416627679107 | 0.816734228124489 | BRD2/NPM1/CHRAC1/SHPRH/DAXX/UBN1/GRWD1/SSR | 8 | FALSE | FALSE |
| robust_down | BP | GO:1990868 | response to chemokine | 8/1829 | 46/10880 | 0.519108698439253 | 0.88416627679107 | 0.816734228124489 | RIPOR1/DUSP1/ZC3H12A/ACKR1/CMKLR1/ITCH/CCL2/R | 8 | FALSE | FALSE |
| robust_down | BP | GO:1990869 | cellular response to chemokine | 8/1829 | 46/10880 | 0.519108698439253 | 0.88416627679107 | 0.816734228124489 | RIPOR1/DUSP1/ZC3H12A/ACKR1/CMKLR1/ITCH/CCL2/R | 8 | FALSE | FALSE |
| robust_down | BP | GO:0048010 | vascular endothelial growth factor receptor signaling p | 9/1829 | 52/10880 | 0.519314521530146 | 0.88416627679107 | 0.816734228124489 | AXL/MMRN2/MMRN1/HGS/PTK2/XBP1/PRKD1/FLT1/IT | 9 | FALSE | FALSE |
| robust_down | BP | GO:0032755 | positive regulation of interleukin-6 production | 10/1829 | 58/10880 | 0.519552349096697 | 0.88416627679107 | 0.816734228124489 | RELA/BCL10/HYAL2/DHX9/XBP1/TLR4/SELENOK/TICAM | 10 | FALSE | FALSE |
| robust_down | BP | GO:1901568 | fatty acid derivative metabolic process | 10/1829 | 58/10880 | 0.519552349096697 | 0.88416627679107 | 0.816734228124489 | HSD17B4/ACSL1/TMEM135/FASN/GGT5/ACSS3/FITM2/ | 10 | FALSE | FALSE |
| robust_down | BP | GO:0001845 | phagolysosome assembly | 3/1829 | 16/10880 | 0.51957715760564 | 0.88416627679107 | 0.816734228124489 | MYO7A/SYT7/PLA2G5 | 3 | FALSE | FALSE |
| robust_down | BP | GO:0002283 | neutrophil activation involved in immune response | 3/1829 | 16/10880 | 0.51957715760564 | 0.88416627679107 | 0.816734228124489 | ANXA3/STXBP3/BCR | 3 | FALSE | FALSE |
| robust_down | BP | GO:0002693 | positive regulation of cellular extravasation | 3/1829 | 16/10880 | 0.51957715760564 | 0.88416627679107 | 0.816734228124489 | ICAM1/LYVE1/IL1R1 | 3 | FALSE | FALSE |
| robust_down | BP | GO:0003096 | renal sodium ion transport | 3/1829 | 16/10880 | 0.51957715760564 | 0.88416627679107 | 0.816734228124489 | WNK3/PPP3CA/SGK1 | 3 | FALSE | FALSE |
| robust_down | BP | GO:0006691 | leukotriene metabolic process | 3/1829 | 16/10880 | 0.51957715760564 | 0.88416627679107 | 0.816734228124489 | GGT5/ALOX5AP/PLA2G5 | 3 | FALSE | FALSE |
| robust_down | BP | GO:0006700 | C21-steroid hormone biosynthetic process | 3/1829 | 16/10880 | 0.51957715760564 | 0.88416627679107 | 0.816734228124489 | CACNA1H/BMP2/EGR1 | 3 | FALSE | FALSE |
| robust_down | BP | GO:0006991 | response to sterol depletion | 3/1829 | 16/10880 | 0.51957715760564 | 0.88416627679107 | 0.816734228124489 | SREBF1/EIF2A/ZBTB7B | 3 | FALSE | FALSE |
| robust_down | BP | GO:0007350 | blastoderm segmentation | 3/1829 | 16/10880 | 0.51957715760564 | 0.88416627679107 | 0.816734228124489 | LAMA5/TBX3/PCSK6 | 3 | FALSE | FALSE |
| robust_down | BP | GO:0009067 | aspartate family amino acid biosynthetic process | 3/1829 | 16/10880 | 0.51957715760564 | 0.88416627679107 | 0.816734228124489 | MTHFR/GOT1/MTHFD1 | 3 | FALSE | FALSE |
| robust_down | BP | GO:0010839 | negative regulation of keratinocyte proliferation | 3/1829 | 16/10880 | 0.51957715760564 | 0.88416627679107 | 0.816734228124489 | PTCH1/CD109/CASK | 3 | FALSE | FALSE |
| robust_down | BP | GO:0010894 | negative regulation of steroid biosynthetic process | 3/1829 | 16/10880 | 0.51957715760564 | 0.88416627679107 | 0.816734228124489 | SNAI1/BMP2/ATP1A1 | 3 | FALSE | FALSE |
| robust_down | BP | GO:0016075 | rRNA catabolic process | 3/1829 | 16/10880 | 0.51957715760564 | 0.88416627679107 | 0.816734228124489 | EXOSC6/PELO/DDX49 | 3 | FALSE | FALSE |
| robust_down | BP | GO:0021522 | spinal cord motor neuron differentiation | 3/1829 | 16/10880 | 0.51957715760564 | 0.88416627679107 | 0.816734228124489 | PTCH1/CLN8/NFE2L1 | 3 | FALSE | FALSE |
| robust_down | BP | GO:0031365 | N-terminal protein amino acid modification | 3/1829 | 16/10880 | 0.51957715760564 | 0.88416627679107 | 0.816734228124489 | NMT2/CREBBP/EP300 | 3 | FALSE | FALSE |
| robust_down | BP | GO:0031629 | synaptic vesicle fusion to presynaptic active zone memb | 3/1829 | 16/10880 | 0.51957715760564 | 0.88416627679107 | 0.816734228124489 | DOC2B/RPH3AL/SYT7 | 3 | FALSE | FALSE |
| robust_down | BP | GO:0032682 | negative regulation of chemokine production | 3/1829 | 16/10880 | 0.51957715760564 | 0.88416627679107 | 0.816734228124489 | KLF4/APOD/EPHA2 | 3 | FALSE | FALSE |
| robust_down | BP | GO:0034497 | protein localization to phagophore assembly site | 3/1829 | 16/10880 | 0.51957715760564 | 0.88416627679107 | 0.816734228124489 | ARFIP2/LRBA/STX17 | 3 | FALSE | FALSE |
| robust_down | BP | GO:0034727 | piecemeal microautophagy of the nucleus | 3/1829 | 16/10880 | 0.51957715760564 | 0.88416627679107 | 0.816734228124489 | SNX30/ULK1/ATG2B | 3 | FALSE | FALSE |
| robust_down | BP | GO:0035795 | negative regulation of mitochondrial membrane permea | 3/1829 | 16/10880 | 0.51957715760564 | 0.88416627679107 | 0.816734228124489 | SLC25A4/ACAA2/BNIP3 | 3 | FALSE | FALSE |
| robust_down | BP | GO:0043567 | regulation of insulin-like growth factor receptor signali | 3/1829 | 16/10880 | 0.51957715760564 | 0.88416627679107 | 0.816734228124489 | BMP2/IGFBP4/PHIP | 3 | FALSE | FALSE |
| robust_down | BP | GO:0045056 | transcytosis | 3/1829 | 16/10880 | 0.51957715760564 | 0.88416627679107 | 0.816734228124489 | PLLP/RAB11A/GPIHBP1 | 3 | FALSE | FALSE |
| robust_down | BP | GO:0055119 | relaxation of cardiac muscle | 3/1829 | 16/10880 | 0.51957715760564 | 0.88416627679107 | 0.816734228124489 | GSN/ATP2A2/ATP1A1 | 3 | FALSE | FALSE |
| robust_down | BP | GO:0060039 | pericardium development | 3/1829 | 16/10880 | 0.51957715760564 | 0.88416627679107 | 0.816734228124489 | BMP2/SMAD3/SOS1 | 3 | FALSE | FALSE |
| robust_down | BP | GO:0060252 | positive regulation of glial cell proliferation | 3/1829 | 16/10880 | 0.51957715760564 | 0.88416627679107 | 0.816734228124489 | PPP1CC/MECP2/NTN1 | 3 | FALSE | FALSE |

| set | ONTOLOGY | ID | Description | GeneRatio | BgRatio | pvalue | p.adjust | qvalue | geneID | Count | contains_NPPA | contains_NPPB |
|---|---|---|---|---|---|---|---|---|---|---|---|---|
| robust_down | BP | GO:0070102 | interleukin-6-mediated signaling pathway | 3/1829 | 16/10880 | 0.51957715760564 | 0.88416627679107 | 0.816734228124489 | RIPK1/SMAD4/SOCS3 | 3 | FALSE | FALSE |
| robust_down | BP | GO:0070233 | negative regulation of T cell apoptotic process | 3/1829 | 16/10880 | 0.51957715760564 | 0.88416627679107 | 0.816734228124489 | ADA/BCL3/TSC22D3 | 3 | FALSE | FALSE |
| robust_down | BP | GO:0070294 | renal sodium ion absorption | 3/1829 | 16/10880 | 0.51957715760564 | 0.88416627679107 | 0.816734228124489 | WNK3/PPP3CA/SGK1 | 3 | FALSE | FALSE |
| robust_down | BP | GO:0070886 | positive regulation of calcineurin-NFAT signaling cascade | 3/1829 | 16/10880 | 0.51957715760564 | 0.88416627679107 | 0.816734228124489 | PTBP1/PPP3CA/LMCD1 | 3 | FALSE | FALSE |
| robust_down | BP | GO:0071359 | cellular response to dsRNA | 3/1829 | 16/10880 | 0.51957715760564 | 0.88416627679107 | 0.816734228124489 | NPM1/DHX9/MAVS | 3 | FALSE | FALSE |
| robust_down | BP | GO:0071391 | cellular response to estrogen stimulus | 3/1829 | 16/10880 | 0.51957715760564 | 0.88416627679107 | 0.816734228124489 | SP1/RARA/SERPINB9 | 3 | FALSE | FALSE |
| robust_down | BP | GO:0097066 | response to thyroid hormone | 3/1829 | 16/10880 | 0.51957715760564 | 0.88416627679107 | 0.816734228124489 | HES1/CTSH/ABCB1 | 3 | FALSE | FALSE |
| robust_down | BP | GO:0097623 | potassium ion export across plasma membrane | 3/1829 | 16/10880 | 0.51957715760564 | 0.88416627679107 | 0.816734228124489 | KCNIP2/KCND3/KCNB1 | 3 | FALSE | FALSE |
| robust_down | BP | GO:0098696 | regulation of neurotransmitter receptor localization to | 3/1829 | 16/10880 | 0.51957715760564 | 0.88416627679107 | 0.816734228124489 | EPB41L3/OLFM1/VPS26B | 3 | FALSE | FALSE |
| robust_down | BP | GO:0099500 | vesicle fusion to plasma membrane | 3/1829 | 16/10880 | 0.51957715760564 | 0.88416627679107 | 0.816734228124489 | DOC2B/RPH3AL/SYT7 | 3 | FALSE | FALSE |
| robust_down | BP | GO:0106058 | positive regulation of calcineurin-mediated signaling | 3/1829 | 16/10880 | 0.51957715760564 | 0.88416627679107 | 0.816734228124489 | PTBP1/PPP3CA/LMCD1 | 3 | FALSE | FALSE |
| robust_down | BP | GO:0110075 | regulation of ferroptosis | 3/1829 | 16/10880 | 0.51957715760564 | 0.88416627679107 | 0.816734228124489 | AIFM2/DHCR7/ADGRG1 | 3 | FALSE | FALSE |
| robust_down | BP | GO:1900034 | regulation of cellular response to heat | 3/1829 | 16/10880 | 0.51957715760564 | 0.88416627679107 | 0.816734228124489 | CREBBP/EP300/SIRT1 | 3 | FALSE | FALSE |
| robust_down | BP | GO:1902036 | regulation of hematopoietic stem cell differentiation | 3/1829 | 16/10880 | 0.51957715760564 | 0.88416627679107 | 0.816734228124489 | SETD1A/ITCH/HSPA9 | 3 | FALSE | FALSE |
| robust_down | BP | GO:1903232 | melanosome assembly | 3/1829 | 16/10880 | 0.51957715760564 | 0.88416627679107 | 0.816734228124489 | AP3S2/RAB32/HPS1 | 3 | FALSE | FALSE |
| robust_down | BP | GO:1903376 | regulation of oxidative stress-induced neuron intrinsic a | 3/1829 | 16/10880 | 0.51957715760564 | 0.88416627679107 | 0.816734228124489 | MMP2/ATF4/NONO | 3 | FALSE | FALSE |
| robust_down | BP | GO:2000010 | positive regulation of protein localization to cell surface | 3/1829 | 16/10880 | 0.51957715760564 | 0.88416627679107 | 0.816734228124489 | STX3/GPD1L/TM9SF4 | 3 | FALSE | FALSE |
| robust_down | BP | GO:2000047 | regulation of cell-cell adhesion mediated by cadherin | 3/1829 | 16/10880 | 0.51957715760564 | 0.88416627679107 | 0.816734228124489 | PTPRU/MAD2L2/RGCC | 3 | FALSE | FALSE |
| robust_down | BP | GO:0006893 | Golgi to plasma membrane transport | 11/1829 | 64/10880 | 0.519812349719842 | 0.88416627679107 | 0.816734228124489 | RACK1/CNST/LPAR1/STXBP5/SYS1/RAB11A/GDI1/YWHA | 11 | FALSE | FALSE |
| robust_down | BP | GO:0030071 | regulation of mitotic metaphase/anaphase transition | 11/1829 | 64/10880 | 0.519812349719842 | 0.88416627679107 | 0.816734228124489 | ZW10/CDK5RAP2/DUSP1/ANAPC5/ACTB/MAD2L2/NSM[illegible] | 11 | FALSE | FALSE |
| robust_down | BP | GO:0042982 | amyloid precursor protein metabolic process | 11/1829 | 64/10880 | 0.519812349719842 | 0.88416627679107 | 0.816734228124489 | RELA/SP1/SOAT1/FLOT2/PSEN1/GSK3A/NAGLU/DHCR2 | 11 | FALSE | FALSE |
| robust_down | BP | GO:0043489 | RNA stabilization | 11/1829 | 64/10880 | 0.519812349719842 | 0.88416627679107 | 0.816734228124489 | METTL1/ZFP36/SECISBP2/DHX9/HNRNPU/NRDE2/LARP1 | 11 | FALSE | FALSE |
| robust_down | BP | GO:0032481 | positive regulation of type I interferon production | 12/1829 | 70/10880 | 0.52008782847953 | 0.88416627679107 | 0.816734228124489 | UAP1/POLR3C/DHX9/IRAK1/POLR3B/SIGLEC1/CD14/TA | 12 | FALSE | FALSE |
| robust_down | BP | GO:1903707 | negative regulation of hemopoiesis | 13/1829 | 76/10880 | 0.520374106123916 | 0.88416627679107 | 0.816734228124489 | GATA2/RARA/ANXA1/MAFB/ZC3H12A/PRDM16/SLC4A2 | 13 | FALSE | FALSE |
| robust_down | BP | GO:0000012 | single strand break repair | 2/1829 | 10/10880 | 0.520575316867645 | 0.88416627679107 | 0.816734228124489 | SIRT1/LIG4 | 2 | FALSE | FALSE |
| robust_down | BP | GO:0000101 | sulfur amino acid transport | 2/1829 | 10/10880 | 0.520575316867645 | 0.88416627679107 | 0.816734228124489 | SLC1A1/NFE2L1 | 2 | FALSE | FALSE |
| robust_down | BP | GO:0000447 | endonucleolytic cleavage in ITS1 to separate SSU-rRNA f | 2/1829 | 10/10880 | 0.520575316867645 | 0.88416627679107 | 0.816734228124489 | RCL1/RRS1 | 2 | FALSE | FALSE |
| robust_down | BP | GO:0002091 | negative regulation of receptor internalization | 2/1829 | 10/10880 | 0.520575316867645 | 0.88416627679107 | 0.816734228124489 | ANXA2/SDCBP | 2 | FALSE | FALSE |
| robust_down | BP | GO:0003128 | heart field specification | 2/1829 | 10/10880 | 0.520575316867645 | 0.88416627679107 | 0.816734228124489 | BMP2/RBPJ | 2 | FALSE | FALSE |
| robust_down | BP | GO:0003413 | chondrocyte differentiation involved in endochondral | 2/1829 | 10/10880 | 0.520575316867645 | 0.88416627679107 | 0.816734228124489 | TSKU/TGFBR2 | 2 | FALSE | FALSE |
| robust_down | BP | GO:0005513 | detection of calcium ion | 2/1829 | 10/10880 | 0.520575316867645 | 0.88416627679107 | 0.816734228124489 | KCNIP2/RYR2 | 2 | FALSE | FALSE |
| robust_down | BP | GO:0006107 | oxaloacetate metabolic process | 2/1829 | 10/10880 | 0.520575316867645 | 0.88416627679107 | 0.816734228124489 | PCK2/GOT1 | 2 | FALSE | FALSE |
| robust_down | BP | GO:0006222 | UMP biosynthetic process | 2/1829 | 10/10880 | 0.520575316867645 | 0.88416627679107 | 0.816734228124489 | CMPK1/UCK1 | 2 | FALSE | FALSE |
| robust_down | BP | GO:0006596 | polyamine biosynthetic process | 2/1829 | 10/10880 | 0.520575316867645 | 0.88416627679107 | 0.816734228124489 | SAT1/AMD1 | 2 | FALSE | FALSE |
| robust_down | BP | GO:0006625 | protein targeting to peroxisome | 2/1829 | 10/10880 | 0.520575316867645 | 0.88416627679107 | 0.816734228124489 | LONP2/HACL1 | 2 | FALSE | FALSE |
| robust_down | BP | GO:0006646 | phosphatidylethanolamine biosynthetic process | 2/1829 | 10/10880 | 0.520575316867645 | 0.88416627679107 | 0.816734228124489 | ETNK2/PCYT2 | 2 | FALSE | FALSE |
| robust_down | BP | GO:0006784 | heme A biosynthetic process | 2/1829 | 10/10880 | 0.520575316867645 | 0.88416627679107 | 0.816734228124489 | HMBS/ALAS1 | 2 | FALSE | FALSE |
| robust_down | BP | GO:0007084 | mitotic nuclear membrane reassembly | 2/1829 | 10/10880 | 0.520575316867645 | 0.88416627679107 | 0.816734228124489 | ANKLE2/RCC1 | 2 | FALSE | FALSE |
| robust_down | BP | GO:0007214 | gamma-aminobutyric acid signaling pathway | 2/1829 | 10/10880 | 0.520575316867645 | 0.88416627679107 | 0.816734228124489 | ATF4/PLCL2 | 2 | FALSE | FALSE |
| robust_down | BP | GO:0008063 | Toll signaling pathway | 2/1829 | 10/10880 | 0.520575316867645 | 0.88416627679107 | 0.816734228124489 | PELI2/IRAK1 | 2 | FALSE | FALSE |
| robust_down | BP | GO:0009138 | pyrimidine nucleoside diphosphate metabolic process | 2/1829 | 10/10880 | 0.520575316867645 | 0.88416627679107 | 0.816734228124489 | CMPK1/AK9 | 2 | FALSE | FALSE |
| robust_down | BP | GO:0009155 | purine deoxyribonucleotide catabolic process | 2/1829 | 10/10880 | 0.520575316867645 | 0.88416627679107 | 0.816734228124489 | ADA/SAMHD1 | 2 | FALSE | FALSE |
| robust_down | BP | GO:0010766 | negative regulation of sodium ion transport | 2/1829 | 10/10880 | 0.520575316867645 | 0.88416627679107 | 0.816734228124489 | OSR1/PRKCE | 2 | FALSE | FALSE |
| robust_down | BP | GO:0010826 | negative regulation of centrosome duplication | 2/1829 | 10/10880 | 0.520575316867645 | 0.88416627679107 | 0.816734228124489 | CDK5RAP2/NPM1 | 2 | FALSE | FALSE |
| robust_down | BP | GO:0015801 | aromatic amino acid transport | 2/1829 | 10/10880 | 0.520575316867645 | 0.88416627679107 | 0.816734228124489 | SLC7A8/SLC7A1 | 2 | FALSE | FALSE |
| robust_down | BP | GO:0015803 | branched-chain amino acid transport | 2/1829 | 10/10880 | 0.520575316867645 | 0.88416627679107 | 0.816734228124489 | SLC7A6/SLC7A8 | 2 | FALSE | FALSE |
| robust_down | BP | GO:0015937 | coenzyme A biosynthetic process | 2/1829 | 10/10880 | 0.520575316867645 | 0.88416627679107 | 0.816734228124489 | COASY/PANK4 | 2 | FALSE | FALSE |
| robust_down | BP | GO:0017062 | respiratory chain complex III assembly | 2/1829 | 10/10880 | 0.520575316867645 | 0.88416627679107 | 0.816734228124489 | SLC25A33/OCIAD2 | 2 | FALSE | FALSE |
| robust_down | BP | GO:0018342 | protein prenylation | 2/1829 | 10/10880 | 0.520575316867645 | 0.88416627679107 | 0.816734228124489 | MUSK/CHM | 2 | FALSE | FALSE |
| robust_down | BP | GO:0030810 | positive regulation of nucleotide biosynthetic process | 2/1829 | 10/10880 | 0.520575316867645 | 0.88416627679107 | 0.816734228124489 | PID1/ENO1 | 2 | FALSE | FALSE |
| robust_down | BP | GO:0030889 | negative regulation of B cell proliferation | 2/1829 | 10/10880 | 0.520575316867645 | 0.88416627679107 | 0.816734228124489 | PKN1/TNFRSF21 | 2 | FALSE | FALSE |
| robust_down | BP | GO:0031126 | sno(s)RNA 3'-end processing | 2/1829 | 10/10880 | 0.520575316867645 | 0.88416627679107 | 0.816734228124489 | EXOSC6/FBL | 2 | FALSE | FALSE |
| robust_down | BP | GO:0032098 | regulation of appetite | 2/1829 | 10/10880 | 0.520575316867645 | 0.88416627679107 | 0.816734228124489 | SLC22A3/FBN1 | 2 | FALSE | FALSE |
| robust_down | BP | GO:0032230 | positive regulation of synaptic transmission, GABAergic | 2/1829 | 10/10880 | 0.520575316867645 | 0.88416627679107 | 0.816734228124489 | NLGN2/PRKCE | 2 | FALSE | FALSE |
| robust_down | BP | GO:0032836 | glomerular basement membrane development | 2/1829 | 10/10880 | 0.520575316867645 | 0.88416627679107 | 0.816734228124489 | COL4A4/MYO1E | 2 | FALSE | FALSE |
| robust_down | BP | GO:0033262 | regulation of nuclear cell cycle DNA replication | 2/1829 | 10/10880 | 0.520575316867645 | 0.88416627679107 | 0.816734228124489 | BCL6/INO80 | 2 | FALSE | FALSE |
| robust_down | BP | GO:0033572 | transferrin transport | 2/1829 | 10/10880 | 0.520575316867645 | 0.88416627679107 | 0.816734228124489 | MCOLN1/REP15 | 2 | FALSE | FALSE |
| robust_down | BP | GO:0033690 | positive regulation of osteoblast proliferation | 2/1829 | 10/10880 | 0.520575316867645 | 0.88416627679107 | 0.816734228124489 | FBLN5/BMP2 | 2 | FALSE | FALSE |
| robust_down | BP | GO:0034551 | mitochondrial respiratory chain complex III assembly | 2/1829 | 10/10880 | 0.520575316867645 | 0.88416627679107 | 0.816734228124489 | SLC25A33/OCIAD2 | 2 | FALSE | FALSE |
| robust_down | BP | GO:0034638 | phosphatidylcholine catabolic process | 2/1829 | 10/10880 | 0.520575316867645 | 0.88416627679107 | 0.816734228124489 | LDLR/PLA2G5 | 2 | FALSE | FALSE |
| robust_down | BP | GO:0034975 | protein folding in endoplasmic reticulum | 2/1829 | 10/10880 | 0.520575316867645 | 0.88416627679107 | 0.816734228124489 | ERO1B/PDIA3 | 2 | FALSE | FALSE |
| robust_down | BP | GO:0035655 | interleukin-18-mediated signaling pathway | 2/1829 | 10/10880 | 0.520575316867645 | 0.88416627679107 | 0.816734228124489 | IL18R1/PDGFB | 2 | FALSE | FALSE |

| set | ONTOLOGY | ID | Description | GeneRatio | BgRatio | pvalue | p.adjust | qvalue | geneID | Count | contains_NPPA | contains_NPPB |
| --- | --- | --- | --- | --- | --- | --- | --- | --- | --- | --- | --- | --- |
| robust_down | BP | GO:0035694 | mitochondrial protein catabolic process | 2/1829 | 10/10880 | 0.520575316867645 | 0.88416627679107 | 0.816734228124489 | BNIP3L/BNIP3 | 2 | FALSE | FALSE |
| robust_down | BP | GO:0036490 | regulation of translation in response to endoplasmic reti | 2/1829 | 10/10880 | 0.520575316867645 | 0.88416627679107 | 0.816734228124489 | NCK1/NCK2 | 2 | FALSE | FALSE |
| robust_down | BP | GO:0036500 | ATF6-mediated unfolded protein response | 2/1829 | 10/10880 | 0.520575316867645 | 0.88416627679107 | 0.816734228124489 | MBTPS1/XBP1 | 2 | FALSE | FALSE |
| robust_down | BP | GO:0040015 | negative regulation of multicellular organism growth | 2/1829 | 10/10880 | 0.520575316867645 | 0.88416627679107 | 0.816734228124489 | PTCH1/RAI1 | 2 | FALSE | FALSE |
| robust_down | BP | GO:0042492 | gamma-delta T cell differentiation | 2/1829 | 10/10880 | 0.520575316867645 | 0.88416627679107 | 0.816734228124489 | EGR3/NCKAP1L | 2 | FALSE | FALSE |
| robust_down | BP | GO:0042541 | hemoglobin biosynthetic process | 2/1829 | 10/10880 | 0.520575316867645 | 0.88416627679107 | 0.816734228124489 | KLF4/ALAS1 | 2 | FALSE | FALSE |
| robust_down | BP | GO:0042749 | regulation of circadian sleep/wake cycle | 2/1829 | 10/10880 | 0.520575316867645 | 0.88416627679107 | 0.816734228124489 | ADA/NR1D1 | 2 | FALSE | FALSE |
| robust_down | BP | GO:0043691 | reverse cholesterol transport | 2/1829 | 10/10880 | 0.520575316867645 | 0.88416627679107 | 0.816734228124489 | ABCA1/ABCG1 | 2 | FALSE | FALSE |
| robust_down | BP | GO:0044029 | positive regulation of gene expression via chromosomal | 2/1829 | 10/10880 | 0.520575316867645 | 0.88416627679107 | 0.816734228124489 | TET3/EGR1 | 2 | FALSE | FALSE |
| robust_down | BP | GO:0044065 | regulation of respiratory system process | 2/1829 | 10/10880 | 0.520575316867645 | 0.88416627679107 | 0.816734228124489 | NLGN2/MECP2 | 2 | FALSE | FALSE |
| robust_down | BP | GO:0044725 | epigenetic programming in the zygotic pronuclei | 2/1829 | 10/10880 | 0.520575316867645 | 0.88416627679107 | 0.816734228124489 | TET3/SUV39H1 | 2 | FALSE | FALSE |
| robust_down | BP | GO:0044793 | host-mediated suppression of viral proces | 2/1829 | 10/10880 | 0.520575316867645 | 0.88416627679107 | 0.816734228124489 | INPP5K/BRD4 | 2 | FALSE | FALSE |
| robust_down | BP | GO:0045019 | negative regulation of nitric oxide biosynthetic process | 2/1829 | 10/10880 | 0.520575316867645 | 0.88416627679107 | 0.816734228124489 | GLA/ZC3H12A | 2 | FALSE | FALSE |
| robust_down | BP | GO:0045040 | protein insertion into mitochondrial outer membrane | 2/1829 | 10/10880 | 0.520575316867645 | 0.88416627679107 | 0.816734228124489 | MTCH1/TOMM40 | 2 | FALSE | FALSE |
| robust_down | BP | GO:0045837 | negative regulation of membrane potential | 2/1829 | 10/10880 | 0.520575316867645 | 0.88416627679107 | 0.816734228124489 | BNIP3L/BNIP3 | 2 | FALSE | FALSE |
| robust_down | BP | GO:0045842 | positive regulation of mitotic metaphase/anaphase trans | 2/1829 | 10/10880 | 0.520575316867645 | 0.88416627679107 | 0.816734228124489 | ANAPC5/NSMCE2 | 2 | FALSE | FALSE |
| robust_down | BP | GO:0046160 | heme a metabolic process | 2/1829 | 10/10880 | 0.520575316867645 | 0.88416627679107 | 0.816734228124489 | HMBS/ALAS1 | 2 | FALSE | FALSE |
| robust_down | BP | GO:0046501 | protoporphyrinogen IX metabolic process | 2/1829 | 10/10880 | 0.520575316867645 | 0.88416627679107 | 0.816734228124489 | HMBS/ALAS1 | 2 | FALSE | FALSE |
| robust_down | BP | GO:0046579 | positive regulation of Ras protein signal transduction | 2/1829 | 10/10880 | 0.520575316867645 | 0.88416627679107 | 0.816734228124489 | CSF1/NGF | 2 | FALSE | FALSE |
| robust_down | BP | GO:0046606 | negative regulation of centrosome cycle | 2/1829 | 10/10880 | 0.520575316867645 | 0.88416627679107 | 0.816734228124489 | CDK5RAP2/NPM1 | 2 | FALSE | FALSE |
| robust_down | BP | GO:0046618 | xenobiotic export from cell | 2/1829 | 10/10880 | 0.520575316867645 | 0.88416627679107 | 0.816734228124489 | ABCB1/ABCG1 | 2 | FALSE | FALSE |
| robust_down | BP | GO:0048388 | endosomal lumen acidification | 2/1829 | 10/10880 | 0.520575316867645 | 0.88416627679107 | 0.816734228124489 | ATP6V0A1/ATP6AP2 | 2 | FALSE | FALSE |
| robust_down | BP | GO:0048548 | regulation of pinocytosis | 2/1829 | 10/10880 | 0.520575316867645 | 0.88416627679107 | 0.816734228124489 | AXL/ANKFY1 | 2 | FALSE | FALSE |
| robust_down | BP | GO:0050665 | hydrogen peroxide biosynthetic process | 2/1829 | 10/10880 | 0.520575316867645 | 0.88416627679107 | 0.816734228124489 | CYBB/ACOX1 | 2 | FALSE | FALSE |
| robust_down | BP | GO:0050909 | sensory perception of taste | 2/1829 | 10/10880 | 0.520575316867645 | 0.88416627679107 | 0.816734228124489 | AZGP1/CD36 | 2 | FALSE | FALSE |
| robust_down | BP | GO:0051412 | response to corticosterone | 2/1829 | 10/10880 | 0.520575316867645 | 0.88416627679107 | 0.816734228124489 | FOS/FOXO3 | 2 | FALSE | FALSE |
| robust_down | BP | GO:0051481 | negative regulation of cytosolic calcium ion concentratio | 2/1829 | 10/10880 | 0.520575316867645 | 0.88416627679107 | 0.816734228124489 | SMAD3/GOT1 | 2 | FALSE | FALSE |
| robust_down | BP | GO:0051549 | positive regulation of keratinocyte migration | 2/1829 | 10/10880 | 0.520575316867645 | 0.88416627679107 | 0.816734228124489 | EPB41L4B/HAS2 | 2 | FALSE | FALSE |
| robust_down | BP | GO:0051775 | response to redox state | 2/1829 | 10/10880 | 0.520575316867645 | 0.88416627679107 | 0.816734228124489 | VASN/RYR2 | 2 | FALSE | FALSE |
| robust_down | BP | GO:0051917 | regulation of fibrinolysis | 2/1829 | 10/10880 | 0.520575316867645 | 0.88416627679107 | 0.816734228124489 | THBD/PLAUR | 2 | FALSE | FALSE |
| robust_down | BP | GO:0061687 | detoxification of inorganic compound | 2/1829 | 10/10880 | 0.520575316867645 | 0.88416627679107 | 0.816734228124489 | MT1E/CAT | 2 | FALSE | FALSE |
| robust_down | BP | GO:0070922 | RISC complex assembly | 2/1829 | 10/10880 | 0.520575316867645 | 0.88416627679107 | 0.816734228124489 | DHX9/PRKRA | 2 | FALSE | FALSE |
| robust_down | BP | GO:0071351 | cellular response to interleukin-18 | 2/1829 | 10/10880 | 0.520575316867645 | 0.88416627679107 | 0.816734228124489 | IL18R1/PDGFB | 2 | FALSE | FALSE |
| robust_down | BP | GO:0071696 | ectodermal placode development | 2/1829 | 10/10880 | 0.520575316867645 | 0.88416627679107 | 0.816734228124489 | EDA/TBX3 | 2 | FALSE | FALSE |
| robust_down | BP | GO:0071732 | cellular response to nitric oxide | 2/1829 | 10/10880 | 0.520575316867645 | 0.88416627679107 | 0.816734228124489 | FOXO1/CDK2 | 2 | FALSE | FALSE |
| robust_down | BP | GO:0072202 | cell differentiation involved in metanephros developmen | 2/1829 | 10/10880 | 0.520575316867645 | 0.88416627679107 | 0.816734228124489 | OSR1/PDGFB | 2 | FALSE | FALSE |
| robust_down | BP | GO:0090713 | immunological memory process | 2/1829 | 10/10880 | 0.520575316867645 | 0.88416627679107 | 0.816734228124489 | EBAG9/BCL6 | 2 | FALSE | FALSE |
| robust_down | BP | GO:0097354 | prenylation | 2/1829 | 10/10880 | 0.520575316867645 | 0.88416627679107 | 0.816734228124489 | MUSK/CHM | 2 | FALSE | FALSE |
| robust_down | BP | GO:0098937 | anterograde dendritic transport | 2/1829 | 10/10880 | 0.520575316867645 | 0.88416627679107 | 0.816734228124489 | FLOT2/KIF5C | 2 | FALSE | FALSE |
| robust_down | BP | GO:0099532 | synaptic vesicle endosomal processing | 2/1829 | 10/10880 | 0.520575316867645 | 0.88416627679107 | 0.816734228124489 | ITSN2/RAB11A | 2 | FALSE | FALSE |
| robust_down | BP | GO:0101024 | mitotic nuclear membrane organization | 2/1829 | 10/10880 | 0.520575316867645 | 0.88416627679107 | 0.816734228124489 | ANKLE2/RCC1 | 2 | FALSE | FALSE |
| robust_down | BP | GO:1900044 | regulation of protein K63-linked ubiquitination | 2/1829 | 10/10880 | 0.520575316867645 | 0.88416627679107 | 0.816734228124489 | SASH1/BIRC2 | 2 | FALSE | FALSE |
| robust_down | BP | GO:1900373 | positive regulation of purine nucleotide biosynthetic pro | 2/1829 | 10/10880 | 0.520575316867645 | 0.88416627679107 | 0.816734228124489 | PID1/ENO1 | 2 | FALSE | FALSE |
| robust_down | BP | GO:1901031 | regulation of response to reactive oxygen species | 2/1829 | 10/10880 | 0.520575316867645 | 0.88416627679107 | 0.816734228124489 | FBLN5/CD36 | 2 | FALSE | FALSE |
| robust_down | BP | GO:1902101 | positive regulation of metaphase/anaphase transition of | 2/1829 | 10/10880 | 0.520575316867645 | 0.88416627679107 | 0.816734228124489 | ANAPC5/NSMCE2 | 2 | FALSE | FALSE |
| robust_down | BP | GO:1903867 | extraembryonic membrane development | 2/1829 | 10/10880 | 0.520575316867645 | 0.88416627679107 | 0.816734228124489 | MAP3K4/E2F8 | 2 | FALSE | FALSE |
| robust_down | BP | GO:1904406 | negative regulation of nitric oxide metabolic process | 2/1829 | 10/10880 | 0.520575316867645 | 0.88416627679107 | 0.816734228124489 | GLA/ZC3H12A | 2 | FALSE | FALSE |
| robust_down | BP | GO:1904666 | regulation of ubiquitin protein ligase activity | 2/1829 | 10/10880 | 0.520575316867645 | 0.88416627679107 | 0.816734228124489 | RPL5/MAD2L2 | 2 | FALSE | FALSE |
| robust_down | BP | GO:1904779 | regulation of protein localization to centrosome | 2/1829 | 10/10880 | 0.520575316867645 | 0.88416627679107 | 0.816734228124489 | CEP250/RAB11A | 2 | FALSE | FALSE |
| robust_down | BP | GO:1904869 | regulation of protein localization to Cajal body | 2/1829 | 10/10880 | 0.520575316867645 | 0.88416627679107 | 0.816734228124489 | TCP1/CCT7 | 2 | FALSE | FALSE |
| robust_down | BP | GO:1904871 | positive regulation of protein localization to Cajal body | 2/1829 | 10/10880 | 0.520575316867645 | 0.88416627679107 | 0.816734228124489 | TCP1/CCT7 | 2 | FALSE | FALSE |
| robust_down | BP | GO:1905288 | vascular associated smooth muscle cell apoptotic proces | 2/1829 | 10/10880 | 0.520575316867645 | 0.88416627679107 | 0.816734228124489 | ATF4/PPARG | 2 | FALSE | FALSE |
| robust_down | BP | GO:1905456 | regulation of lymphoid progenitor cell differentiation | 2/1829 | 10/10880 | 0.520575316867645 | 0.88416627679107 | 0.816734228124489 | HES1/SOS1 | 2 | FALSE | FALSE |
| robust_down | BP | GO:1905459 | regulation of vascular associated smooth muscle cell apo | 2/1829 | 10/10880 | 0.520575316867645 | 0.88416627679107 | 0.816734228124489 | ATF4/PPARG | 2 | FALSE | FALSE |
| robust_down | BP | GO:1990314 | cellular response to insulin-like growth factor stimulus | 2/1829 | 10/10880 | 0.520575316867645 | 0.88416627679107 | 0.816734228124489 | SLC25A33/FBN1 | 2 | FALSE | FALSE |
| robust_down | BP | GO:2000392 | regulation of lamellipodium morphogenesis | 2/1829 | 10/10880 | 0.520575316867645 | 0.88416627679107 | 0.816734228124489 | CORO1C/RREB1 | 2 | FALSE | FALSE |
| robust_down | BP | GO:2001171 | positive regulation of ATP biosynthetic process | 2/1829 | 10/10880 | 0.520575316867645 | 0.88416627679107 | 0.816734228124489 | PID1/ENO1 | 2 | FALSE | FALSE |
| robust_down | BP | GO:0071900 | regulation of protein serine/threonine kinase activity | 15/1829 | 88/10880 | 0.520966606272186 | 0.88416627679107 | 0.816734228124489 | SASH1/PDGFRB/HGS/DUSP1/SIRT1/SERTAD1/MAP3K4/P | 15 | FALSE | FALSE |
| robust_down | BP | GO:0001933 | negative regulation of protein phosphorylation | 16/1829 | 94/10880 | 0.521268610302983 | 0.88416627679107 | 0.816734228124489 | GPRC5A/PTPN13/NPM1/DEPTOR/DUSP1/ZFYVE28/ZC3H | 16 | FALSE | FALSE |
| robust_down | BP | GO:0022612 | gland morphogenesis | 16/1829 | 94/10880 | 0.521268610302983 | 0.88416627679107 | 0.816734228124489 | MMP2/STAT6/EGFR/PTCH1/LIMS2/LAMA5/CSF1/EDA/A | 16 | FALSE | FALSE |
| robust_down | BP | GO:0045931 | positive regulation of mitotic cell cycle | 16/1829 | 94/10880 | 0.521268610302983 | 0.88416627679107 | 0.816734228124489 | EGFR/HES1/PBX1/ANXA1/ANAPC5/TMOD3/USP2/EIF4 | 16 | FALSE | FALSE |
| robust_down | BP | GO:0051983 | regulation of chromosome segregation | 16/1829 | 94/10880 | 0.521268610302983 | 0.88416627679107 | 0.816734228124489 | ZW10/CDK5RAP2/DUSP1/ANAPC5/SIRT1/ACTB/MAD2L2 | 16 | FALSE | FALSE |

| set | ONTOLOGY | ID | Description | GeneRatio | BgRatio | pvalue | p.adjust | qvalue | geneID | Count | contains_NPPA | contains_NPPB |
|---|---|---|---|---|---|---|---|---|---|---|---|---|
| robust_down | BP | GO:0006446 | regulation of translational initiation | 17/1829 | 100/10880 | 0.521572518017468 | 0.884195167153569 | 0.816760915127302 | EIF4EBP2/ATF4/EIF2B5/EIF3B/NPM1/YTHDF1/RHEB/EIF | 17 | FALSE | FALSE |
| robust_down | BP | GO:0006493 | protein O-linked glycosylation | 18/1829 | 106/10880 | 0.521877323877256 | 0.884195167153569 | 0.816760915127302 | UST/TMTC2/CHST7/HS6ST1/GALNT15/B3GNT7/GXYLT1/ | 18 | FALSE | FALSE |
| robust_down | BP | GO:0008277 | regulation of G protein-coupled receptor signaling path | 19/1829 | 112/10880 | 0.522182265463479 | 0.884195167153569 | 0.816760915127302 | NMT2/GRK5/PALM/RACK1/C3/RPH3AL/ADA/PPP3CA/K[illegible] | 19 | FALSE | FALSE |
| robust_down | BP | GO:0009152 | purine ribonucleotide biosynthetic process | 19/1829 | 112/10880 | 0.522182265463479 | 0.884195167153569 | 0.816760915127302 | PID1/ADA/ENO1/MT-ND1/ATIC/SLC25A13/MT-ND2/GM | 19 | FALSE | FALSE |
| robust_down | BP | GO:0016331 | morphogenesis of embryonic epithelium | 19/1829 | 112/10880 | 0.522182265463479 | 0.884195167153569 | 0.816760915127302 | BRD2/PTCH1/SKI/LAMA5/CECR2/DVL1/RGMA/RARA/BC | 19 | FALSE | FALSE |
| robust_down | BP | GO:0031333 | negative regulation of protein-containing complex asse | 20/1829 | 118/10880 | 0.522486761882907 | 0.884195167153569 | 0.816760915127302 | GSN/EPS8/CTNNBIP1/BIRC2/EP300/ANKRD27/THRA/UL | 20 | FALSE | FALSE |
| robust_down | BP | GO:0070374 | positive regulation of ERK1 and ERK2 cascade | 20/1829 | 118/10880 | 0.522486761882907 | 0.884195167153569 | 0.816760915127302 | SPRY2/EGFR/ICAM1/AKAP12/TEK/MARCO/PDGFRB/PDG | 20 | FALSE | FALSE |
| robust_down | BP | GO:0051168 | nuclear export | 26/1829 | 154/10880 | 0.524285673658819 | 0.886948153763589 | 0.81930394176493 | MALT1/POM121/NPM1/NUP214/HNRNPA2B1/THOC6/N | 26 | FALSE | FALSE |
| robust_down | BP | GO:0061013 | regulation of mRNA catabolic process | 27/1829 | 160/10880 | 0.52457909794517 | 0.887153295605993 | 0.819493438207748 | ZFP36L2/TNKS1BP1/NPM1/DIS3L2/CNOT10/YTHDF1/SA | 27 | FALSE | FALSE |
| robust_down | BP | GO:0051650 | establishment of vesicle localization | 29/1829 | 172/10880 | 0.525159695231795 | 0.887843802339056 | 0.820131282579838 | CADPS2/MYO7A/UNC13B/MLPH/PREB/SYBU/HGS/AP3S | 29 | FALSE | FALSE |
| robust_down | BP | GO:0070372 | regulation of ERK1 and ERK2 cascade | 31/1829 | 184/10880 | 0.525731793134632 | 0.888519491644066 | 0.820755439593587 | KLF4/SPRY2/EGFR/ICAM1/AKAP12/TEK/MARCO/PDGFR | 31 | FALSE | FALSE |
| robust_down | BP | GO:0030100 | regulation of endocytosis | 39/1829 | 232/10880 | 0.527936158493895 | 0.891952467120997 | 0.82392659489539 | GATA2/RACK1/AXL/C3/LPAR1/PLLP/IL15RA/PPP3CA/R | 39 | FALSE | FALSE |
| robust_down | BP | GO:0002221 | pattern recognition receptor signaling pathway | 40/1829 | 238/10880 | 0.528202623275397 | 0.892110166416952 | 0.824072267056994 | PEPD/RELA/PTPRS/BIRC2/GPATCH3/UFD1/TNIP2/BIRC | 40 | FALSE | FALSE |
| robust_down | BP | GO:0008015 | blood circulation | 63/1829 | 376/10880 | 0.533866870991449 | 0.901381384737528 | 0.832636404298589 | GSN/SREBF1/SERPING1/MMP2/ACSM3/CTNNBIP1/COR[illegible] | 63 | FALSE | FALSE |
| robust_down | BP | GO:0006413 | translational initiation | 24/1829 | 143/10880 | 0.538719677233157 | 0.908077698019855 | 0.83882201486018 | MTIF3/EIF4EBP2/ATF4/RPS5/EIF2B5/EIF3B/NPM1/YTHD | 24 | FALSE | FALSE |
| robust_down | BP | GO:0050920 | regulation of chemotaxis | 23/1829 | 137/10880 | 0.53874236474677 | 0.908077698019855 | 0.83882201486018 | LPAR1/CSF1/PDGFRB/PDGFRA/RAC1/DUSP1/YTHDF1/S | 23 | FALSE | FALSE |
| robust_down | BP | GO:1905037 | autophagosome organization | 23/1829 | 137/10880 | 0.53874236474677 | 0.908077698019855 | 0.83882201486018 | SNX30/NUPR1/TOM1/EP300/TBC1D12/DEPTOR/SEC22B | 23 | FALSE | FALSE |
| robust_down | BP | GO:0050851 | antigen receptor-mediated signaling pathway | 22/1829 | 131/10880 | 0.538785318896447 | 0.908077698019855 | 0.83882201486018 | RELA/MALT1/ADA/EIF2B5/NFKBIZ/BCL10/ZC3H12A/PSE | 22 | FALSE | FALSE |
| robust_down | BP | GO:0010212 | response to ionizing radiation | 20/1829 | 119/10880 | 0.538943748027184 | 0.908077698019855 | 0.83882201486018 | KDM1A/THBD/WRN/RAD1/VCAM1/TNKS1BP1/LCN10/E[illegible] | 20 | FALSE | FALSE |
| robust_down | BP | GO:0031047 | regulatory ncRNA-mediated gene silencing | 19/1829 | 113/10880 | 0.539066500726322 | 0.908077698019855 | 0.83882201486018 | RIPK1/SND1/CNOT10/HNRNPA2B1/ZC3H7B/SMAD3/HN | 19 | FALSE | FALSE |
| robust_down | BP | GO:0099175 | regulation of postsynapse organization | 19/1829 | 113/10880 | 0.539066500726322 | 0.908077698019855 | 0.83882201486018 | PTPRS/BAIAP2/RPS6KA5/LZTS3/DVL1/TRIM47/DBN1/R | 19 | FALSE | FALSE |
| robust_down | BP | GO:0050852 | T cell receptor signaling pathway | 17/1829 | 101/10880 | 0.539423129037828 | 0.90838149801697 | 0.839102645169955 | RELA/MALT1/ADA/EIF2B5/NFKBIZ/BCL10/ZC3H12A/PSE | 17 | FALSE | FALSE |
| robust_down | BP | GO:0034440 | lipid oxidation | 15/1829 | 89/10880 | 0.539973496020906 | 0.909011246323335 | 0.839684364932869 | IRS1/IRS2/HSD17B4/ACACB/APOD/ACADVL/HADHA/LO | 15 | FALSE | FALSE |
| robust_down | BP | GO:1990748 | cellular detoxification | 14/1829 | 83/10880 | 0.540345016157543 | 0.909339604265127 | 0.839987680244906 | AIFM2/FBLN5/UBIAD1/TPO/MGST1/TXNRD3/SLC22A3/[illegible] | 14 | FALSE | FALSE |
| robust_down | BP | GO:0097581 | lamellipodium organization | 13/1829 | 77/10880 | 0.540798624544341 | 0.909508913928521 | 0.840144077294733 | WASF2/CYFIP1/MYO9B/RAC1/EPHA2/ARFIP2/RHOD/NC[illegible] | 13 | FALSE | FALSE |
| robust_down | BP | GO:1902117 | positive regulation of organelle assembly | 13/1829 | 77/10880 | 0.540798624544341 | 0.909508913928521 | 0.840144077294733 | GPSM2/SNX30/LPAR1/PIP4K2C/ULK1/SDCBP/POC1B/RA | 13 | FALSE | FALSE |
| robust_down | BP | GO:0008593 | regulation of Notch signaling pathway | 12/1829 | 71/10880 | 0.541352713761979 | 0.909846879978955 | 0.840456267940972 | GATA2/TM2D3/HES1/TSPAN14/ZMIZ1/CCNC/ACVRL1/M | 12 | FALSE | FALSE |
| robust_down | BP | GO:0060078 | regulation of postsynaptic membrane potential | 12/1829 | 71/10880 | 0.541352713761979 | 0.909846879978955 | 0.840456267940972 | NLGN2/BAIAP2/UNC13B/DVL1/PPP3CA/S1PR2/MECP2/ | 12 | FALSE | FALSE |
| robust_down | BP | GO:0035282 | segmentation | 11/1829 | 65/10880 | 0.542031639257033 | 0.910394079886405 | 0.84096173496202 | EP300/LAMA5/TBX3/MAFB/SMAD3/OSR1/PALB2/PSEN1 | 11 | FALSE | FALSE |
| robust_down | BP | GO:1902099 | regulation of metaphase/anaphase transition of cell cycl | 11/1829 | 65/10880 | 0.542031639257033 | 0.910394079886405 | 0.84096173496202 | ZW10/CDK5RAP2/DUSP1/ANAPC5/ACTB/MAD2L2/NSM[illegible] | 11 | FALSE | FALSE |
| robust_down | BP | GO:0014910 | regulation of smooth muscle cell migration | 10/1829 | 59/10880 | 0.542868403303258 | 0.910908786135359 | 0.841437186494141 | LPAR1/FOXO4/PDGFRB/GNA12/ADAMTS1/XBP1/PDGFB/ | 10 | FALSE | FALSE |
| robust_down | BP | GO:0048644 | muscle organ morphogenesis | 10/1829 | 59/10880 | 0.542868403303258 | 0.910908786135359 | 0.841437186494141 | TGFBR3/BMP2/MYH6/ENG/NAGLU/SMAD4/TGFBR1/DS[illegible] | 10 | FALSE | FALSE |
| robust_down | BP | GO:0051205 | protein insertion into membrane | 10/1829 | 59/10880 | 0.542868403303258 | 0.910908786135359 | 0.841437186494141 | EGFR/MTCH1/UBL4A/BAG6/TOMM40/TMCO1/NCLN/N | 10 | FALSE | FALSE |
| robust_down | BP | GO:0120193 | tight junction organization | 9/1829 | 53/10880 | 0.543908963920683 | 0.912058042076249 | 0.842498792991062 | SNAI1/RAC1/ACVRL1/EPHA2/RPS6/PLEC/PARD3/TGFBR | 9 | FALSE | FALSE |
| robust_down | BP | GO:0141137 | positive regulation of gene expression, epigenetic | 9/1829 | 53/10880 | 0.543908963920683 | 0.912058042076249 | 0.842498792991062 | KDM1A/EP300/TET3/EGR1/RBBP5/GLYR1/PHF2/ALKBH1 | 9 | FALSE | FALSE |
| robust_down | BP | GO:0030031 | cell projection assembly | 71/1829 | 425/10880 | 0.544479930020949 | 0.912058042076249 | 0.842498792991062 | GSN/PMP22/EMP3/WASF2/PALM/TTLL5/EPS8/SPATA6/[illegible] | 71 | FALSE | FALSE |
| robust_down | BP | GO:0002534 | cytokine production involved in inflammatory response | 8/1829 | 47/10880 | 0.545219468034843 | 0.912058042076249 | 0.842498792991062 | RELA/APOD/ZC3H12A/ZFP36/TLR4/NFKBIA/PER1/TICAM | 8 | FALSE | FALSE |
| robust_down | BP | GO:0045947 | negative regulation of translational initiation | 8/1829 | 47/10880 | 0.545219468034843 | 0.912058042076249 | 0.842498792991062 | EIF4EBP2/ATF4/RHEB/EIF4EBP1/FMR1/C8orf88/EIF2AK4 | 8 | FALSE | FALSE |
| robust_down | BP | GO:0048332 | mesoderm morphogenesis | 8/1829 | 47/10880 | 0.545219468034843 | 0.912058042076249 | 0.842498792991062 | KLF4/SNAI1/TBX3/ITGB4/EPHA2/SMAD3/AHDC1/ITGA3 | 8 | FALSE | FALSE |
| robust_down | BP | GO:1900015 | regulation of cytokine production involved in inflammat | 8/1829 | 47/10880 | 0.545219468034843 | 0.912058042076249 | 0.842498792991062 | RELA/APOD/ZC3H12A/ZFP36/TLR4/NFKBIA/PER1/TICAM | 8 | FALSE | FALSE |
| robust_down | BP | GO:0006356 | regulation of transcription by RNA polymerase I | 7/1829 | 41/10880 | 0.546899070008759 | 0.912058042076249 | 0.842498792991062 | CREBBP/ATF4/SF3B1/BAZ1B/BAZ2A/DEDD/FLNA | 7 | FALSE | FALSE |
| robust_down | BP | GO:0019674 | NAD+ metabolic process | 7/1829 | 41/10880 | 0.546899070008759 | 0.912058042076249 | 0.842498792991062 | SLC25A13/GOT1/OGDH/GPD1L/SLC25A12/SLC25A18/CD | 7 | FALSE | FALSE |
| robust_down | BP | GO:0030219 | megakaryocyte differentiation | 7/1829 | 41/10880 | 0.546899070008759 | 0.912058042076249 | 0.842498792991062 | GATA2/WASF2/ZNF385A/EP300/SP3/FLNA/UBA5 | 7 | FALSE | FALSE |
| robust_down | BP | GO:0048260 | positive regulation of receptor-mediated endocytosis | 7/1829 | 41/10880 | 0.546899070008759 | 0.912058042076249 | 0.842498792991062 | C3/ANXA2/TBC1D5/FMR1/ARRB2/CD63/AP2A1 | 7 | FALSE | FALSE |
| robust_down | BP | GO:0072595 | maintenance of protein localization in organelle | 7/1829 | 41/10880 | 0.546899070008759 | 0.912058042076249 | 0.842498792991062 | MORC3/SYNE1/TOPORS/SUN2/HNRNPU/TAF8/RANGAP | 7 | FALSE | FALSE |
| robust_down | BP | GO:1901224 | positive regulation of non-canonical NF-kappaB signal tr | 7/1829 | 41/10880 | 0.546899070008759 | 0.912058042076249 | 0.842498792991062 | RELA/SASH1/RIPK1/EDA/IL18R1/RHOA/ACTN4 | 7 | FALSE | FALSE |
| robust_down | BP | GO:1901607 | alpha-amino acid biosynthetic process | 7/1829 | 41/10880 | 0.546899070008759 | 0.912058042076249 | 0.842498792991062 | GLUL/SHMT1/GLUD1/MTHFR/GOT1/MTHFD1/CTH | 7 | FALSE | FALSE |
| robust_down | BP | GO:2000573 | positive regulation of DNA biosynthetic process | 7/1829 | 41/10880 | 0.546899070008759 | 0.912058042076249 | 0.842498792991062 | PDGFRB/USP1/TCP1/NOX4/PDGFB/CCT7/TNKS2 | 7 | FALSE | FALSE |
| robust_down | BP | GO:0003180 | aortic valve morphogenesis | 6/1829 | 35/10880 | 0.54910423400148 | 0.912058042076249 | 0.842498792991062 | ADAMTS5/SNAI1/TGFBR2/ELN/RHOA/HEYL | 6 | FALSE | FALSE |
| robust_down | BP | GO:0006084 | acetyl-CoA metabolic process | 6/1829 | 35/10880 | 0.54910423400148 | 0.912058042076249 | 0.842498792991062 | ACACB/ACSS1/FASN/TPK1/MLYCD/ACACA | 6 | FALSE | FALSE |
| robust_down | BP | GO:0007631 | feeding behavior | 6/1829 | 35/10880 | 0.54910423400148 | 0.912058042076249 | 0.842498792991062 | NEGR1/TMEM63B/FOS/BBIP1/CPT1A/EIF2AK4 | 6 | FALSE | FALSE |
| robust_down | BP | GO:0010659 | cardiac muscle cell apoptotic process | 6/1829 | 35/10880 | 0.54910423400148 | 0.912058042076249 | 0.842498792991062 | NUPR1/ATP2A2/MAP3K5/PDPK1/SMAD4/BNIP3 | 6 | FALSE | FALSE |
| robust_down | BP | GO:0033628 | regulation of cell adhesion mediated by integrin | 6/1829 | 35/10880 | 0.54910423400148 | 0.912058042076249 | 0.842498792991062 | ADA/EPHA2/ACER2/DPP4/PTK2/NCKAP1L | 6 | FALSE | FALSE |
| robust_down | BP | GO:0035337 | fatty-acyl-CoA metabolic process | 6/1829 | 35/10880 | 0.54910423400148 | 0.912058042076249 | 0.842498792991062 | HSD17B4/ACSL1/FASN/FITM2/BCKDHB/ACACA | 6 | FALSE | FALSE |
| robust_down | BP | GO:0050829 | defense response to Gram-negative bacterium | 6/1829 | 35/10880 | 0.54910423400148 | 0.912058042076249 | 0.842498792991062 | NFKBIZ/RNASE6/TLR4/PRKD1/OPTN/MPEG1 | 6 | FALSE | FALSE |
| robust_down | BP | GO:0086091 | regulation of heart rate by cardiac conduction | 6/1829 | 35/10880 | 0.54910423400148 | 0.912058042076249 | 0.842498792991062 | JUP/AKAP9/DSG2/YWHAE/KCND3/DSP | 6 | FALSE | FALSE |
| robust_down | BP | GO:0000377 | RNA splicing, via transesterification reactions with bulg | 46/1829 | 276/10880 | 0.551488567605206 | 0.912058042076249 | 0.842498792991062 | CWF19L2/ILF3/CDK13/PTBP1/PRPF8/PUF60/RBM19/N | 46 | FALSE | FALSE |
| robust_down | BP | GO:0000398 | mRNA splicing, via spliceosome | 46/1829 | 276/10880 | 0.551488567605206 | 0.912058042076249 | 0.842498792991062 | CWF19L2/ILF3/CDK13/PTBP1/PRPF8/PUF60/RBM19/N | 46 | FALSE | FALSE |
| robust_down | BP | GO:0010959 | regulation of metal ion transport | 38/1829 | 228/10880 | 0.551526880900787 | 0.912058042076249 | 0.842498792991062 | HES1/ATF4/PDGFRB/KCNIP2/WNK3/PPP3CA/CASK/GNB[illegible] | 38 | FALSE | FALSE |
| robust_down | BP | GO:0002833 | positive regulation of response to biotic stimulus | 52/1829 | 312/10880 | 0.551723402552547 | 0.912058042076249 | 0.842498792991062 | PEPD/RELA/SASH1/PTPRS/CREBBP/BIRC2/GPATCH3/EP | 52 | FALSE | FALSE |
| robust_down | BP | GO:0048738 | cardiac muscle tissue development | 33/1829 | 198/10880 | 0.55186821112038 | 0.912058042076249 | 0.842498792991062 | SKI/MAML1/PDGFRB/TGFBR3/PDGFRA/BMP2/RARA/KC[illegible] | 33 | FALSE | FALSE |
| robust_down | BP | GO:0000289 | nuclear-transcribed mRNA poly(A) tail shortening | 5/1829 | 29/10880 | 0.552098968428418 | 0.912058042076249 | 0.842498792991062 | TNKS1BP1/CNOT10/SAMD4B/ZFP36/PABPC1 | 5 | FALSE | FALSE |

| set | ONTOLOGY | ID | Description | GeneRatio | BgRatio | pvalue | p.adjust | qvalue | geneID | Count | contains_NPPA | contains_NPPB |
|---|---|---|---|---|---|---|---|---|---|---|---|---|
| robust_down | BP | GO:0001945 | lymph vessel development | 5/1829 | 29/10880 | 0.552098968428418 | 0.912058042076249 | 0.842498792991062 | SOX18/ACVRL1/EPHA2/NPR2/PKD1 | 5 | FALSE | FALSE |
| robust_down | BP | GO:0010591 | regulation of lamellipodium assembly | 5/1829 | 29/10880 | 0.552098968428418 | 0.912058042076249 | 0.842498792991062 | WASF2/CYFIP1/RAC1/EPHA2/BIN3 | 5 | FALSE | FALSE |
| robust_down | BP | GO:0035601 | protein deacylation | 5/1829 | 29/10880 | 0.552098968428418 | 0.912058042076249 | 0.842498792991062 | EP300/TPPP/SIRT1/BRMS1/FLNA | 5 | FALSE | FALSE |
| robust_down | BP | GO:0043300 | regulation of leukocyte degranulation | 5/1829 | 29/10880 | 0.552098968428418 | 0.912058042076249 | 0.842498792991062 | GATA2/PDPK1/VAMP8/BCR/NCKAP1L | 5 | FALSE | FALSE |
| robust_down | BP | GO:0045879 | negative regulation of smoothened signaling pathway | 5/1829 | 29/10880 | 0.552098968428418 | 0.912058042076249 | 0.842498792991062 | RACK1/PTCH1/GPR161/IFT122/MEGF8 | 5 | FALSE | FALSE |
| robust_down | BP | GO:0045933 | positive regulation of muscle contraction | 5/1829 | 29/10880 | 0.552098968428418 | 0.912058042076249 | 0.842498792991062 | ADA/ENO1/ADRA2B/ATP1A1/RHOA | 5 | FALSE | FALSE |
| robust_down | BP | GO:0098815 | modulation of excitatory postsynaptic potential | 5/1829 | 29/10880 | 0.552098968428418 | 0.912058042076249 | 0.842498792991062 | NLGN2/BAIAP2/DVL1/S1PR2/CBLN1 | 5 | FALSE | FALSE |
| robust_down | BP | GO:1903955 | positive regulation of protein targeting to mitochondrio | 5/1829 | 29/10880 | 0.552098968428418 | 0.912058042076249 | 0.842498792991062 | RHOU/GSK3A/ARIH2/RNF31/UBE2L3 | 5 | FALSE | FALSE |
| robust_down | BP | GO:0043123 | positive regulation of canonical NF-kappaB signal transd | 31/1829 | 186/10880 | 0.552104285060143 | 0.912058042076249 | 0.842498792991062 | LTBR/RELA/MALT1/BIRC2/LPAR1/TNIP2/BIRC3/RIPK1/ | 31 | FALSE | FALSE |
| robust_down | BP | GO:0055080 | monoatomic cation homeostasis | 66/1829 | 396/10880 | 0.552774332501449 | 0.912058042076249 | 0.842498792991062 | SCARA5/PTH1R/TMTC2/SLC9A7/ATP6V0A1/MCOLN1/AT | 66 | FALSE | FALSE |
| robust_down | BP | GO:0008380 | RNA splicing | 68/1829 | 408/10880 | 0.552962535555894 | 0.912058042076249 | 0.842498792991062 | CWF19L2/ILF3/CDK13/PTBP1/PRPF8/PUF60/TSEN2/R | 68 | FALSE | FALSE |
| robust_down | BP | GO:0070085 | glycosylation | 25/1829 | 150/10880 | 0.553316002094849 | 0.912058042076249 | 0.842498792991062 | MGAT1/ALG12/TMTC2/MAN1A1/GALNT15/B3GNT7/ST6 | 25 | FALSE | FALSE |
| robust_down | BP | GO:0080135 | regulation of cellular response to stress | 75/1829 | 450/10880 | 0.553671268927781 | 0.912058042076249 | 0.842498792991062 | KLF4/ZNF385A/NUPR1/RACK1/AIFM2/EGFR/KDM1A/FB | 75 | FALSE | FALSE |
| robust_down | BP | GO:0035264 | multicellular organism growth | 21/1829 | 126/10880 | 0.554757288182772 | 0.912058042076249 | 0.842498792991062 | TNS2/PTCH1/EP300/CSF1/ATN1/RARA/WDTC1/GPAT4/[illegible] | 21 | FALSE | FALSE |
| robust_down | BP | GO:0000466 | maturation of 5.8S rRNA from tricistronic rRNA transcri | 4/1829 | 23/10880 | 0.556371347770764 | 0.912058042076249 | 0.842498792991062 | FTSJ3/RCL1/WDR12/RRS1 | 4 | FALSE | FALSE |
| robust_down | BP | GO:0006699 | bile acid biosynthetic process | 4/1829 | 23/10880 | 0.556371347770764 | 0.912058042076249 | 0.842498792991062 | SIRT1/NR1D1/ERRFI1/OSBPL1A | 4 | FALSE | FALSE |
| robust_down | BP | GO:0019081 | viral translation | 4/1829 | 23/10880 | 0.556371347770764 | 0.912058042076249 | 0.842498792991062 | PTBP1/EIF3B/FURIN/EIF2AK4 | 4 | FALSE | FALSE |
| robust_down | BP | GO:0021517 | ventral spinal cord development | 4/1829 | 23/10880 | 0.556371347770764 | 0.912058042076249 | 0.842498792991062 | GATA2/PTCH1/CLN8/NFE2L1 | 4 | FALSE | FALSE |
| robust_down | BP | GO:0031342 | negative regulation of cell killing | 4/1829 | 23/10880 | 0.556371347770764 | 0.912058042076249 | 0.842498792991062 | ARRB2/SERPINB9/NECTIN2/NCKAP1L | 4 | FALSE | FALSE |
| robust_down | BP | GO:0032414 | positive regulation of ion transmembrane transporter ac | 4/1829 | 23/10880 | 0.556371347770764 | 0.912058042076249 | 0.842498792991062 | WNK3/TCAF1/HTT/ACTN4 | 4 | FALSE | FALSE |
| robust_down | BP | GO:0046427 | positive regulation of receptor signaling pathway via JA | 4/1829 | 23/10880 | 0.556371347770764 | 0.912058042076249 | 0.842498792991062 | HES1/EP300/USP1/OCIAD2 | 4 | FALSE | FALSE |
| robust_down | BP | GO:0048854 | brain morphogenesis | 4/1829 | 23/10880 | 0.556371347770764 | 0.912058042076249 | 0.842498792991062 | AKT3/PSEN1/SOS1/FOXO3 | 4 | FALSE | FALSE |
| robust_down | BP | GO:0061615 | glycolytic process through fructose-6-phosphate | 4/1829 | 23/10880 | 0.556371347770764 | 0.912058042076249 | 0.842498792991062 | ENO1/FOXK2/FOXK1/GALK1 | 4 | FALSE | FALSE |
| robust_down | BP | GO:0097421 | liver regeneration | 4/1829 | 23/10880 | 0.556371347770764 | 0.912058042076249 | 0.842498792991062 | PTCH1/GUCD1/CPT1A/CEBPB | 4 | FALSE | FALSE |
| robust_down | BP | GO:0110154 | RNA decapping | 4/1829 | 23/10880 | 0.556371347770764 | 0.912058042076249 | 0.842498792991062 | EDC4/ZFP36/FMR1/PATL1 | 4 | FALSE | FALSE |
| robust_down | BP | GO:1900242 | regulation of synaptic vesicle endocytosis | 4/1829 | 23/10880 | 0.556371347770764 | 0.912058042076249 | 0.842498792991062 | RAC1/SYT7/ACTB/SNX9 | 4 | FALSE | FALSE |
| robust_down | BP | GO:0051224 | negative regulation of protein transport | 15/1829 | 90/10880 | 0.558736800732126 | 0.912058042076249 | 0.842498792991062 | SREBF1/IRS1/PIM3/JAGN1/NEO1/APOD/FOXO1/KCNJ11 | 15 | FALSE | FALSE |
| robust_down | BP | GO:0030278 | regulation of ossification | 14/1829 | 84/10880 | 0.559754444451474 | 0.912058042076249 | 0.842498792991062 | RXRA/PBX1/CSF1/BMP2/RFLNB/SMAD3/OSR1/ACVR1B | 14 | FALSE | FALSE |
| robust_down | BP | GO:0043255 | regulation of carbohydrate biosynthetic process | 13/1829 | 78/10880 | 0.560926575216754 | 0.912058042076249 | 0.842498792991062 | IRS1/PTH1R/IRS2/EP300/FOXO1/SIRT1/GSK3A/PPP1R3F | 13 | FALSE | FALSE |
| robust_down | BP | GO:0062014 | negative regulation of small molecule metabolic process | 13/1829 | 78/10880 | 0.560926575216754 | 0.912058042076249 | 0.842498792991062 | PID1/NUPR1/EP300/ACACB/SNAI1/BMP2/ACADVL/WDT | 13 | FALSE | FALSE |
| robust_down | BP | GO:0044042 | glucan metabolic process | 12/1829 | 72/10880 | 0.562286169278439 | 0.912058042076249 | 0.842498792991062 | IRS1/IRS2/NPC1/PPP1CC/PYGL/NR1D1/GSK3A/PPP1R3F | 12 | FALSE | FALSE |
| robust_down | BP | GO:1902369 | negative regulation of RNA catabolic process | 12/1829 | 72/10880 | 0.562286169278439 | 0.912058042076249 | 0.842498792991062 | METTL1/ZFP36/SECISBP2/DHX9/HNRNPU/NRDE2/LARP1 | 12 | FALSE | FALSE |
| robust_down | BP | GO:0000027 | ribosomal large subunit assembly | 3/1829 | 17/10880 | 0.562951527218955 | 0.912058042076249 | 0.842498792991062 | RPL5/DHX30/RRS1 | 3 | FALSE | FALSE |
| robust_down | BP | GO:0000479 | endonucleolytic cleavage of tricistronic rRNA transcript | 3/1829 | 17/10880 | 0.562951527218955 | 0.912058042076249 | 0.842498792991062 | TBL3/RCL1/RRS1 | 3 | FALSE | FALSE |
| robust_down | BP | GO:0001975 | response to amphetamine | 3/1829 | 17/10880 | 0.562951527218955 | 0.912058042076249 | 0.842498792991062 | PDE1B/SLC1A1/NR4A2 | 3 | FALSE | FALSE |
| robust_down | BP | GO:0002716 | negative regulation of natural killer cell mediated immur | 3/1829 | 17/10880 | 0.562951527218955 | 0.912058042076249 | 0.842498792991062 | ARRB2/SERPINB9/NECTIN2 | 3 | FALSE | FALSE |
| robust_down | BP | GO:0006337 | nucleosome disassembly | 3/1829 | 17/10880 | 0.562951527218955 | 0.912058042076249 | 0.842498792991062 | GRWD1/SMARCD2/SSRP1 | 3 | FALSE | FALSE |
| robust_down | BP | GO:0007274 | neuromuscular synaptic transmission | 3/1829 | 17/10880 | 0.562951527218955 | 0.912058042076249 | 0.842498792991062 | EGR3/LARGE1/VPS54 | 3 | FALSE | FALSE |
| robust_down | BP | GO:0008045 | motor neuron axon guidance | 3/1829 | 17/10880 | 0.562951527218955 | 0.912058042076249 | 0.842498792991062 | RAC1/KIF5C/MYCBP2 | 3 | FALSE | FALSE |
| robust_down | BP | GO:0010469 | regulation of signaling receptor activity | 3/1829 | 17/10880 | 0.562951527218955 | 0.912058042076249 | 0.842498792991062 | GPRC5A/ZFYVE28/ERRFI1 | 3 | FALSE | FALSE |
| robust_down | BP | GO:0010715 | regulation of extracellular matrix disassembly | 3/1829 | 17/10880 | 0.562951527218955 | 0.912058042076249 | 0.842498792991062 | TIMP3/CST3/DPP4 | 3 | FALSE | FALSE |
| robust_down | BP | GO:0031053 | primary miRNA processing | 3/1829 | 17/10880 | 0.562951527218955 | 0.912058042076249 | 0.842498792991062 | HNRNPA2B1/SMAD3/DDX5 | 3 | FALSE | FALSE |
| robust_down | BP | GO:0032331 | negative regulation of chondrocyte differentiation | 3/1829 | 17/10880 | 0.562951527218955 | 0.912058042076249 | 0.842498792991062 | RFLNB/TGFBR1/NR5A2 | 3 | FALSE | FALSE |
| robust_down | BP | GO:0032816 | positive regulation of natural killer cell activation | 3/1829 | 17/10880 | 0.562951527218955 | 0.912058042076249 | 0.842498792991062 | AXL/IL15RA/TICAM1 | 3 | FALSE | FALSE |
| robust_down | BP | GO:0035590 | purinergic nucleotide receptor signaling pathway | 3/1829 | 17/10880 | 0.562951527218955 | 0.912058042076249 | 0.842498792991062 | ADA/PTAFR/P2RY14 | 3 | FALSE | FALSE |
| robust_down | BP | GO:0035929 | steroid hormone secretion | 3/1829 | 17/10880 | 0.562951527218955 | 0.912058042076249 | 0.842498792991062 | AGTR1/KDM5B/SELENOM | 3 | FALSE | FALSE |
| robust_down | BP | GO:0035988 | chondrocyte proliferation | 3/1829 | 17/10880 | 0.562951527218955 | 0.912058042076249 | 0.842498792991062 | MMP14/NPR2/ERRFI1 | 3 | FALSE | FALSE |
| robust_down | BP | GO:0043043 | peptide biosynthetic process | 3/1829 | 17/10880 | 0.562951527218955 | 0.912058042076249 | 0.842498792991062 | GGT5/SLC1A1/FURIN | 3 | FALSE | FALSE |
| robust_down | BP | GO:0043304 | regulation of mast cell degranulation | 3/1829 | 17/10880 | 0.562951527218955 | 0.912058042076249 | 0.842498792991062 | GATA2/PDPK1/VAMP8 | 3 | FALSE | FALSE |
| robust_down | BP | GO:0045717 | negative regulation of fatty acid biosynthetic process | 3/1829 | 17/10880 | 0.562951527218955 | 0.912058042076249 | 0.842498792991062 | ACADVL/WDTC1/SIRT1 | 3 | FALSE | FALSE |
| robust_down | BP | GO:0045939 | negative regulation of steroid metabolic process | 3/1829 | 17/10880 | 0.562951527218955 | 0.912058042076249 | 0.842498792991062 | SNAI1/BMP2/ATP1A1 | 3 | FALSE | FALSE |
| robust_down | BP | GO:0045953 | negative regulation of natural killer cell mediated cytoto | 3/1829 | 17/10880 | 0.562951527218955 | 0.912058042076249 | 0.842498792991062 | ARRB2/SERPINB9/NECTIN2 | 3 | FALSE | FALSE |
| robust_down | BP | GO:0045987 | positive regulation of smooth muscle contraction | 3/1829 | 17/10880 | 0.562951527218955 | 0.912058042076249 | 0.842498792991062 | ADA/ADRA2B/RHOA | 3 | FALSE | FALSE |
| robust_down | BP | GO:0046426 | negative regulation of receptor signaling pathway via JA | 3/1829 | 17/10880 | 0.562951527218955 | 0.912058042076249 | 0.842498792991062 | BCL3/HGS/SOCS3 | 3 | FALSE | FALSE |
| robust_down | BP | GO:0046697 | decidualization | 3/1829 | 17/10880 | 0.562951527218955 | 0.912058042076249 | 0.842498792991062 | JUNB/DEDD/ASH1L | 3 | FALSE | FALSE |
| robust_down | BP | GO:0048261 | negative regulation of receptor-mediated endocytosis | 3/1829 | 17/10880 | 0.562951527218955 | 0.912058042076249 | 0.842498792991062 | RAC1/ANXA2/SDCBP | 3 | FALSE | FALSE |
| robust_down | BP | GO:0048333 | mesodermal cell differentiation | 3/1829 | 17/10880 | 0.562951527218955 | 0.912058042076249 | 0.842498792991062 | KLF4/ITGB4/ITGA3 | 3 | FALSE | FALSE |
| robust_down | BP | GO:0048566 | embryonic digestive tract development | 3/1829 | 17/10880 | 0.562951527218955 | 0.912058042076249 | 0.842498792991062 | ADA/PDGFRA/RBPMS2 | 3 | FALSE | FALSE |
| robust_down | BP | GO:0051988 | regulation of attachment of spindle microtubules to kin | 3/1829 | 17/10880 | 0.562951527218955 | 0.912058042076249 | 0.842498792991062 | ZW10/SIRT1/HNRNPU | 3 | FALSE | FALSE |
| robust_down | BP | GO:0071499 | cellular response to laminar fluid shear stress | 3/1829 | 17/10880 | 0.562951527218955 | 0.912058042076249 | 0.842498792991062 | KLF4/PDPK1/XBP1 | 3 | FALSE | FALSE |
| robust_down | BP | GO:0072574 | hepatocyte proliferation | 3/1829 | 17/10880 | 0.562951527218955 | 0.912058042076249 | 0.842498792991062 | LIMS2/CEBPB/XBP1 | 3 | FALSE | FALSE |
| robust_down | BP | GO:0072575 | epithelial cell proliferation involved in liver morphogene | 3/1829 | 17/10880 | 0.562951527218955 | 0.912058042076249 | 0.842498792991062 | LIMS2/CEBPB/XBP1 | 3 | FALSE | FALSE |

| set | ONTOLOGY | ID | Description | GeneRatio | BgRatio | pvalue | p.adjust | qvalue | geneID | Count | contains_NPPA | contains_NPPB |
|---|---|---|---|---|---|---|---|---|---|---|---|---|
| robust_down | BP | GO:0095500 | acetylcholine receptor signaling pathway | 3/1829 | 17/10880 | 0.562951527218955 | 0.912058042076249 | 0.842498792991062 | GNAQ/GNA11/LARGE1 | 3 | FALSE | FALSE |
| robust_down | BP | GO:0097707 | ferroptosis | 3/1829 | 17/10880 | 0.562951527218955 | 0.912058042076249 | 0.842498792991062 | AIFM2/DHCR7/ADGRG1 | 3 | FALSE | FALSE |
| robust_down | BP | GO:1900119 | positive regulation of execution phase of apoptosis | 3/1829 | 17/10880 | 0.562951527218955 | 0.912058042076249 | 0.842498792991062 | RIPK1/ZC3H12A/TNFRSF1A | 3 | FALSE | FALSE |
| robust_down | BP | GO:2000647 | negative regulation of stem cell proliferation | 3/1829 | 17/10880 | 0.562951527218955 | 0.912058042076249 | 0.842498792991062 | PTCH1/CD109/RBPJ | 3 | FALSE | FALSE |
| robust_down | BP | GO:0003073 | regulation of systemic arterial blood pressure | 11/1829 | 66/10880 | 0.563876638404338 | 0.912058042076249 | 0.842498792991062 | CORO2B/EMP2/AGTR1/MECP2/ENG/GSK3A/ECE1/PDGF | 11 | FALSE | FALSE |
| robust_down | BP | GO:0008589 | regulation of smoothened signaling pathway | 11/1829 | 66/10880 | 0.563876638404338 | 0.912058042076249 | 0.842498792991062 | GAS1/RACK1/PTCH1/CREBBP/GPR161/IFT122/DLG5/RO[illegible] | 11 | FALSE | FALSE |
| robust_down | BP | GO:0060291 | long-term synaptic potentiation | 11/1829 | 66/10880 | 0.563876638404338 | 0.912058042076249 | 0.842498792991062 | NFATC4/YTHDF1/SLC1A1/ADCY1/MECP2/FAM107A/MP[illegible] | 11 | FALSE | FALSE |
| robust_down | BP | GO:0030166 | proteoglycan biosynthetic process | 10/1829 | 60/10880 | 0.565756447066459 | 0.912058042076249 | 0.842498792991062 | UST/CHST7/HS6ST1/B3GNT7/HS3ST3B1/DSEL/CSGALNA | 10 | FALSE | FALSE |
| robust_down | BP | GO:1990266 | neutrophil migration | 10/1829 | 60/10880 | 0.565756447066459 | 0.912058042076249 | 0.842498792991062 | JAGN1/EMP2/RAC1/DPP4/IL1R1/C3AR1/PPIA/SRP54/NC | 10 | FALSE | FALSE |
| robust_down | BP | GO:0007411 | axon guidance | 25/1829 | 151/10880 | 0.567775867441403 | 0.912058042076249 | 0.842498792991062 | PTCH1/CYFIP1/RPS6KA5/EPHB6/DVL1/NEO1/RAC1/YTH | 25 | FALSE | FALSE |
| robust_down | BP | GO:0016073 | snRNA metabolic process | 9/1829 | 54/10880 | 0.568006484642362 | 0.912058042076249 | 0.842498792991062 | INTS1/INTS6/EXOSC6/POLR3B/ICE1/ELL/INTS12/METTL4 | 9 | FALSE | FALSE |
| robust_down | BP | GO:0030500 | regulation of bone mineralization | 9/1829 | 54/10880 | 0.568006484642362 | 0.912058042076249 | 0.842498792991062 | RXRA/BMP2/RFLNB/SMAD3/OSR1/FAM20C/SRGN/SUV | 9 | FALSE | FALSE |
| robust_down | BP | GO:0140115 | export across plasma membrane | 9/1829 | 54/10880 | 0.568006484642362 | 0.912058042076249 | 0.842498792991062 | KCNIP2/ABCB1/ABCA1/YWHAE/ATP1A1/KCND3/ABCC4/ | 9 | FALSE | FALSE |
| robust_down | BP | GO:0051494 | negative regulation of cytoskeleton organization | 21/1829 | 127/10880 | 0.570485635304262 | 0.912058042076249 | 0.842498792991062 | GSN/WASF2/EPS8/CORO2B/ARHGAP6/CDK5RAP2/NPM[illegible] | 21 | FALSE | FALSE |
| robust_down | BP | GO:0120031 | plasma membrane bounded cell projection assembly | 69/1829 | 416/10880 | 0.570728846439823 | 0.912058042076249 | 0.842498792991062 | GSN/PMP22/EMP3/WASF2/PALM/TTLL5/EPS8/SPATA6/[illegible] | 69 | FALSE | FALSE |
| robust_down | BP | GO:0060420 | regulation of heart growth | 8/1829 | 48/10880 | 0.570742365692432 | 0.912058042076249 | 0.842498792991062 | ACACB/TGFBR3/MYH6/GSK3A/G6PD/TGFBR1/PIM1/RBP | 8 | FALSE | FALSE |
| robust_down | BP | GO:0140694 | membraneless organelle assembly | 60/1829 | 362/10880 | 0.5711507463949 | 0.912058042076249 | 0.842498792991062 | GSN/GPSM2/NEGR1/STAG1/AUP1/PDGFRB/STAG2/DHX | 60 | FALSE | FALSE |
| robust_down | BP | GO:0035148 | tube formation | 19/1829 | 115/10880 | 0.5722780288756 | 0.912058042076249 | 0.842498792991062 | BRD2/PTCH1/SKI/CECR2/EDA/RGMA/MMRN2/RARA/BC | 19 | FALSE | FALSE |
| robust_down | BP | GO:0002823 | negative regulation of adaptive immune response based | 7/1829 | 42/10880 | 0.574136078415796 | 0.912058042076249 | 0.842498792991062 | ZC3H12A/IL27RA/IL1RL1/BCL6/NCKAP1L/ZBTB7B/ZDHH | 7 | FALSE | FALSE |
| robust_down | BP | GO:0042267 | natural killer cell mediated cytotoxicity | 7/1829 | 42/10880 | 0.574136078415796 | 0.912058042076249 | 0.842498792991062 | LYST/ARRB2/SERPINB9/PIK3CB/NECTIN2/TUBB4B/TUBB | 7 | FALSE | FALSE |
| robust_down | BP | GO:0070830 | bicellular tight junction assembly | 7/1829 | 42/10880 | 0.574136078415796 | 0.912058042076249 | 0.842498792991062 | SNAI1/RAC1/ACVRL1/EPHA2/RPS6/PARD3/NPHP4 | 7 | FALSE | FALSE |
| robust_down | BP | GO:0097720 | calcineurin-mediated signaling | 7/1829 | 42/10880 | 0.574136078415796 | 0.912058042076249 | 0.842498792991062 | PTBP1/PPP3CA/NFATC4/LMCD1/NFATC3/NFAT5/NR5A2 | 7 | FALSE | FALSE |
| robust_down | BP | GO:1901379 | regulation of potassium ion transmembrane transport | 7/1829 | 42/10880 | 0.574136078415796 | 0.912058042076249 | 0.842498792991062 | KCNIP2/GNB2/KCNAB2/CD63/YWHAE/FLNA/KCNIP3 | 7 | FALSE | FALSE |
| robust_down | BP | GO:1902743 | regulation of lamellipodium organization | 7/1829 | 42/10880 | 0.574136078415796 | 0.912058042076249 | 0.842498792991062 | WASF2/CYFIP1/RAC1/EPHA2/CORO1C/BIN3/RREB1 | 7 | FALSE | FALSE |
| robust_down | BP | GO:0051146 | striated muscle cell differentiation | 40/1829 | 242/10880 | 0.574422417093922 | 0.912058042076249 | 0.842498792991062 | ADAMTS5/SKI/MAML1/NACA/PDGFRB/PDGFRA/CACNA[illegible] | 40 | FALSE | FALSE |
| robust_down | BP | GO:0001325 | formation of extrachromosomal circular DNA | 2/1829 | 11/10880 | 0.574527538245586 | 0.912058042076249 | 0.842498792991062 | WRN/XRCC5 | 2 | FALSE | FALSE |
| robust_down | BP | GO:0006012 | galactose metabolic process | 2/1829 | 11/10880 | 0.574527538245586 | 0.912058042076249 | 0.842498792991062 | GALK2/GALK1 | 2 | FALSE | FALSE |
| robust_down | BP | GO:0006167 | AMP biosynthetic process | 2/1829 | 11/10880 | 0.574527538245586 | 0.912058042076249 | 0.842498792991062 | ADA/ATIC | 2 | FALSE | FALSE |
| robust_down | BP | GO:0006307 | DNA alkylation repair | 2/1829 | 11/10880 | 0.574527538245586 | 0.912058042076249 | 0.842498792991062 | ALKBH3/OTUD4 | 2 | FALSE | FALSE |
| robust_down | BP | GO:0006686 | sphingomyelin biosynthetic process | 2/1829 | 11/10880 | 0.574527538245586 | 0.912058042076249 | 0.842498792991062 | SAMD8/SPTLC1 | 2 | FALSE | FALSE |
| robust_down | BP | GO:0006750 | glutathione biosynthetic process | 2/1829 | 11/10880 | 0.574527538245586 | 0.912058042076249 | 0.842498792991062 | GGT5/SLC1A1 | 2 | FALSE | FALSE |
| robust_down | BP | GO:0007008 | outer mitochondrial membrane organization | 2/1829 | 11/10880 | 0.574527538245586 | 0.912058042076249 | 0.842498792991062 | MTCH1/TOMM40 | 2 | FALSE | FALSE |
| robust_down | BP | GO:0007158 | neuron cell-cell adhesion | 2/1829 | 11/10880 | 0.574527538245586 | 0.912058042076249 | 0.842498792991062 | NLGN2/NINJ2 | 2 | FALSE | FALSE |
| robust_down | BP | GO:0007213 | G protein-coupled acetylcholine receptor signaling path | 2/1829 | 11/10880 | 0.574527538245586 | 0.912058042076249 | 0.842498792991062 | GNAQ/GNA11 | 2 | FALSE | FALSE |
| robust_down | BP | GO:0008611 | ether lipid biosynthetic process | 2/1829 | 11/10880 | 0.574527538245586 | 0.912058042076249 | 0.842498792991062 | FASN/LPCAT2 | 2 | FALSE | FALSE |
| robust_down | BP | GO:0009086 | methionine biosynthetic process | 2/1829 | 11/10880 | 0.574527538245586 | 0.912058042076249 | 0.842498792991062 | MTHFR/MTHFD1 | 2 | FALSE | FALSE |
| robust_down | BP | GO:0009158 | ribonucleoside monophosphate catabolic process | 2/1829 | 11/10880 | 0.574527538245586 | 0.912058042076249 | 0.842498792991062 | DPYD/ADA | 2 | FALSE | FALSE |
| robust_down | BP | GO:0009174 | pyrimidine ribonucleoside monophosphate biosynthetic | 2/1829 | 11/10880 | 0.574527538245586 | 0.912058042076249 | 0.842498792991062 | CMPK1/UCK1 | 2 | FALSE | FALSE |
| robust_down | BP | GO:0010831 | positive regulation of myotube differentiation | 2/1829 | 11/10880 | 0.574527538245586 | 0.912058042076249 | 0.842498792991062 | MAML1/MMP14 | 2 | FALSE | FALSE |
| robust_down | BP | GO:0010867 | positive regulation of triglyceride biosynthetic process | 2/1829 | 11/10880 | 0.574527538245586 | 0.912058042076249 | 0.842498792991062 | SREBF1/LDLR | 2 | FALSE | FALSE |
| robust_down | BP | GO:0015732 | prostaglandin transport | 2/1829 | 11/10880 | 0.574527538245586 | 0.912058042076249 | 0.842498792991062 | SLCO4A1/ABCC4 | 2 | FALSE | FALSE |
| robust_down | BP | GO:0030049 | muscle filament sliding | 2/1829 | 11/10880 | 0.574527538245586 | 0.912058042076249 | 0.842498792991062 | MYH6/MYL6 | 2 | FALSE | FALSE |
| robust_down | BP | GO:0030502 | negative regulation of bone mineralization | 2/1829 | 11/10880 | 0.574527538245586 | 0.912058042076249 | 0.842498792991062 | RFLNB/SRGN | 2 | FALSE | FALSE |
| robust_down | BP | GO:0031272 | regulation of pseudopodium assembly | 2/1829 | 11/10880 | 0.574527538245586 | 0.912058042076249 | 0.842498792991062 | CDC42EP2/CDC42EP4 | 2 | FALSE | FALSE |
| robust_down | BP | GO:0031274 | positive regulation of pseudopodium assembly | 2/1829 | 11/10880 | 0.574527538245586 | 0.912058042076249 | 0.842498792991062 | CDC42EP2/CDC42EP4 | 2 | FALSE | FALSE |
| robust_down | BP | GO:0031952 | regulation of protein autophosphorylation | 2/1829 | 11/10880 | 0.574527538245586 | 0.912058042076249 | 0.842498792991062 | ERRFI1/PDGFB | 2 | FALSE | FALSE |
| robust_down | BP | GO:0032486 | Rap protein signal transduction | 2/1829 | 11/10880 | 0.574527538245586 | 0.912058042076249 | 0.842498792991062 | RAP1B/RAPGEF1 | 2 | FALSE | FALSE |
| robust_down | BP | GO:0033540 | fatty acid beta-oxidation using acyl-CoA oxidase | 2/1829 | 11/10880 | 0.574527538245586 | 0.912058042076249 | 0.842498792991062 | HSD17B4/ACOX1 | 2 | FALSE | FALSE |
| robust_down | BP | GO:0034114 | regulation of heterotypic cell-cell adhesion | 2/1829 | 11/10880 | 0.574527538245586 | 0.912058042076249 | 0.842498792991062 | KLF4/MYADM | 2 | FALSE | FALSE |
| robust_down | BP | GO:0034309 | primary alcohol biosynthetic process | 2/1829 | 11/10880 | 0.574527538245586 | 0.912058042076249 | 0.842498792991062 | CACNA1H/BMP2 | 2 | FALSE | FALSE |
| robust_down | BP | GO:0036151 | phosphatidylcholine acyl-chain remodeling | 2/1829 | 11/10880 | 0.574527538245586 | 0.912058042076249 | 0.842498792991062 | LPCAT2/LPCAT3 | 2 | FALSE | FALSE |
| robust_down | BP | GO:0042755 | eating behavior | 2/1829 | 11/10880 | 0.574527538245586 | 0.912058042076249 | 0.842498792991062 | BBIP1/CPT1A | 2 | FALSE | FALSE |
| robust_down | BP | GO:0042921 | nuclear receptor-mediated glucocorticoid signaling pat | 2/1829 | 11/10880 | 0.574527538245586 | 0.912058042076249 | 0.842498792991062 | CREBRF/PER1 | 2 | FALSE | FALSE |
| robust_down | BP | GO:0043144 | sno(s)RNA processing | 2/1829 | 11/10880 | 0.574527538245586 | 0.912058042076249 | 0.842498792991062 | EXOSC6/FBL | 2 | FALSE | FALSE |
| robust_down | BP | GO:0043306 | positive regulation of mast cell degranulation | 2/1829 | 11/10880 | 0.574527538245586 | 0.912058042076249 | 0.842498792991062 | GATA2/VAMP8 | 2 | FALSE | FALSE |
| robust_down | BP | GO:0043353 | enucleate erythrocyte differentiation | 2/1829 | 11/10880 | 0.574527538245586 | 0.912058042076249 | 0.842498792991062 | RAC1/SP3 | 2 | FALSE | FALSE |
| robust_down | BP | GO:0044857 | plasma membrane raft organization | 2/1829 | 11/10880 | 0.574527538245586 | 0.912058042076249 | 0.842498792991062 | EMP2/IQGAP1 | 2 | FALSE | FALSE |
| robust_down | BP | GO:0045606 | positive regulation of epidermal cell differentiation | 2/1829 | 11/10880 | 0.574527538245586 | 0.912058042076249 | 0.842498792991062 | PTCH1/NCOA3 | 2 | FALSE | FALSE |
| robust_down | BP | GO:0046504 | glycerol ether biosynthetic process | 2/1829 | 11/10880 | 0.574527538245586 | 0.912058042076249 | 0.842498792991062 | FASN/LPCAT2 | 2 | FALSE | FALSE |
| robust_down | BP | GO:0046641 | positive regulation of alpha-beta T cell proliferation | 2/1829 | 11/10880 | 0.574527538245586 | 0.912058042076249 | 0.842498792991062 | CD55/TGFBR2 | 2 | FALSE | FALSE |
| robust_down | BP | GO:0048012 | hepatocyte growth factor receptor signaling pathway | 2/1829 | 11/10880 | 0.574527538245586 | 0.912058042076249 | 0.842498792991062 | RAC1/MET | 2 | FALSE | FALSE |
| robust_down | BP | GO:0050847 | progesterone receptor signaling pathway | 2/1829 | 11/10880 | 0.574527538245586 | 0.912058042076249 | 0.842498792991062 | NCOA1/ERRFI1 | 2 | FALSE | FALSE |

| set | ONTOLOGY | ID | Description | GeneRatio | BgRatio | pvalue | p.adjust | qvalue | geneID | Count | contains_NPPA | contains_NPPB |
|---|---|---|---|---|---|---|---|---|---|---|---|---|
| robust_down | BP | GO:0051177 | meiotic sister chromatid cohesion | 2/1829 | 11/10880 | 0.574527538245586 | 0.912058042076249 | 0.842498792991062 | PPP2R5D/SMC3 | 2 | FALSE | FALSE |
| robust_down | BP | GO:0051547 | regulation of keratinocyte migration | 2/1829 | 11/10880 | 0.574527538245586 | 0.912058042076249 | 0.842498792991062 | EPB41L4B/HAS2 | 2 | FALSE | FALSE |
| robust_down | BP | GO:0060004 | reflex | 2/1829 | 11/10880 | 0.574527538245586 | 0.912058042076249 | 0.842498792991062 | SLC1A1/ALDH1A3 | 2 | FALSE | FALSE |
| robust_down | BP | GO:0060088 | auditory receptor cell stereocilium organization | 2/1829 | 11/10880 | 0.574527538245586 | 0.912058042076249 | 0.842498792991062 | MYO7A/TRIOBP | 2 | FALSE | FALSE |
| robust_down | BP | GO:0060263 | regulation of respiratory burst | 2/1829 | 11/10880 | 0.574527538245586 | 0.912058042076249 | 0.842498792991062 | RAC1/BCR | 2 | FALSE | FALSE |
| robust_down | BP | GO:0070213 | protein auto-ADP-ribosylation | 2/1829 | 11/10880 | 0.574527538245586 | 0.912058042076249 | 0.842498792991062 | PARP6/TNKS2 | 2 | FALSE | FALSE |
| robust_down | BP | GO:0070673 | response to interleukin-18 | 2/1829 | 11/10880 | 0.574527538245586 | 0.912058042076249 | 0.842498792991062 | IL18R1/PDGFB | 2 | FALSE | FALSE |
| robust_down | BP | GO:0071233 | cellular response to L-leucine | 2/1829 | 11/10880 | 0.574527538245586 | 0.912058042076249 | 0.842498792991062 | EP300/UBR2 | 2 | FALSE | FALSE |
| robust_down | BP | GO:0071360 | cellular response to exogenous dsRNA | 2/1829 | 11/10880 | 0.574527538245586 | 0.912058042076249 | 0.842498792991062 | DHX9/MAVS | 2 | FALSE | FALSE |
| robust_down | BP | GO:0071468 | cellular response to acidic pH | 2/1829 | 11/10880 | 0.574527538245586 | 0.912058042076249 | 0.842498792991062 | GPR4/GNAQ | 2 | FALSE | FALSE |
| robust_down | BP | GO:0071679 | commissural neuron axon guidance | 2/1829 | 11/10880 | 0.574527538245586 | 0.912058042076249 | 0.842498792991062 | PTCH1/ADAM17 | 2 | FALSE | FALSE |
| robust_down | BP | GO:0072497 | mesenchymal stem cell differentiation | 2/1829 | 11/10880 | 0.574527538245586 | 0.912058042076249 | 0.842498792991062 | PDGFRA/SOX5 | 2 | FALSE | FALSE |
| robust_down | BP | GO:0075522 | IRES-dependent viral translational initiation | 2/1829 | 11/10880 | 0.574527538245586 | 0.912058042076249 | 0.842498792991062 | PTBP1/EIF3B | 2 | FALSE | FALSE |
| robust_down | BP | GO:0090385 | phagosome-lysosome fusion | 2/1829 | 11/10880 | 0.574527538245586 | 0.912058042076249 | 0.842498792991062 | SYT7/PLA2G5 | 2 | FALSE | FALSE |
| robust_down | BP | GO:0090656 | t-circle formation | 2/1829 | 11/10880 | 0.574527538245586 | 0.912058042076249 | 0.842498792991062 | WRN/XRCC5 | 2 | FALSE | FALSE |
| robust_down | BP | GO:0090737 | telomere maintenance via telomere trimming | 2/1829 | 11/10880 | 0.574527538245586 | 0.912058042076249 | 0.842498792991062 | WRN/XRCC5 | 2 | FALSE | FALSE |
| robust_down | BP | GO:0150078 | positive regulation of neuroinflammatory response | 2/1829 | 11/10880 | 0.574527538245586 | 0.912058042076249 | 0.842498792991062 | NUPR1/CTSC | 2 | FALSE | FALSE |
| robust_down | BP | GO:1901970 | positive regulation of mitotic sister chromatid separatio | 2/1829 | 11/10880 | 0.574527538245586 | 0.912058042076249 | 0.842498792991062 | ANAPC5/NSMCE2 | 2 | FALSE | FALSE |
| robust_down | BP | GO:1902969 | mitotic DNA replication | 2/1829 | 11/10880 | 0.574527538245586 | 0.912058042076249 | 0.842498792991062 | POLA1/BCL6 | 2 | FALSE | FALSE |
| robust_down | BP | GO:1904322 | cellular response to forskolin | 2/1829 | 11/10880 | 0.574527538245586 | 0.912058042076249 | 0.842498792991062 | PIM3/ADCY1 | 2 | FALSE | FALSE |
| robust_down | BP | GO:1990822 | basic amino acid transmembrane transport | 2/1829 | 11/10880 | 0.574527538245586 | 0.912058042076249 | 0.842498792991062 | SLC7A6/SLC7A1 | 2 | FALSE | FALSE |
| robust_down | BP | GO:2000774 | positive regulation of cellular senescence | 2/1829 | 11/10880 | 0.574527538245586 | 0.912058042076249 | 0.842498792991062 | MORC3/SIRT1 | 2 | FALSE | FALSE |
| robust_down | BP | GO:0014902 | myotube differentiation | 15/1829 | 91/10880 | 0.577220957697533 | 0.914632517081764 | 0.844876922435319 | ADAMTS5/SKI/MAML1/NACA/CACNA1H/NEO1/PPP3CA/ | 15 | FALSE | FALSE |
| robust_down | BP | GO:0048144 | fibroblast proliferation | 15/1829 | 91/10880 | 0.577220957697533 | 0.914632517081764 | 0.844876922435319 | NUPR1/MORC3/EGFR/SKI/PDGFRA/ZMIZ1/RRN3/FAM11 | 15 | FALSE | FALSE |
| robust_down | BP | GO:0033044 | regulation of chromosome organization | 32/1829 | 194/10880 | 0.57752974267127 | 0.914632517081764 | 0.844876922435319 | KLF4/ZW10/CDK5RAP2/DUSP1/ANAPC5/HNRNPA2B1/SI | 32 | FALSE | FALSE |
| robust_down | BP | GO:0046434 | organophosphate catabolic process | 32/1829 | 194/10880 | 0.57752974267127 | 0.914632517081764 | 0.844876922435319 | MGAT1/SMPD4/NUPR1/DPYD/EP300/ADA/ENO1/NUDT[illegible] | 32 | FALSE | FALSE |
| robust_down | BP | GO:0001941 | postsynaptic membrane organization | 6/1829 | 36/10880 | 0.578456699625358 | 0.914632517081764 | 0.844876922435319 | MUSK/NLGN2/DVL1/RAC1/SHISA6/ZDHHC2 | 6 | FALSE | FALSE |
| robust_down | BP | GO:0032615 | interleukin-12 production | 6/1829 | 36/10880 | 0.578456699625358 | 0.914632517081764 | 0.844876922435319 | RELA/ARRB2/MAST2/CMKLR1/TLR4/CD36 | 6 | FALSE | FALSE |
| robust_down | BP | GO:0032655 | regulation of interleukin-12 production | 6/1829 | 36/10880 | 0.578456699625358 | 0.914632517081764 | 0.844876922435319 | RELA/ARRB2/MAST2/CMKLR1/TLR4/CD36 | 6 | FALSE | FALSE |
| robust_down | BP | GO:0034063 | stress granule assembly | 6/1829 | 36/10880 | 0.578456699625358 | 0.914632517081764 | 0.844876922435319 | YTHDF1/METTL1/FMR1/G3BP1/QKI/DYNC1H1 | 6 | FALSE | FALSE |
| robust_down | BP | GO:0035272 | exocrine system development | 6/1829 | 36/10880 | 0.578456699625358 | 0.914632517081764 | 0.844876922435319 | EGFR/LAMA5/EDA/XBP1/SRP54/NR5A2 | 6 | FALSE | FALSE |
| robust_down | BP | GO:0044331 | cell-cell adhesion mediated by cadherin | 6/1829 | 36/10880 | 0.578456699625358 | 0.914632517081764 | 0.844876922435319 | CDH19/PTPRU/MAD2L2/CD2AP/RGCC/PRKD1 | 6 | FALSE | FALSE |
| robust_down | BP | GO:0048066 | developmental pigmentation | 6/1829 | 36/10880 | 0.578456699625358 | 0.914632517081764 | 0.844876922435319 | ANKRD27/GNA11/RAB32/CD63/SPNS2/ATP6AP2 | 6 | FALSE | FALSE |
| robust_down | BP | GO:0090224 | regulation of spindle organization | 6/1829 | 36/10880 | 0.578456699625358 | 0.914632517081764 | 0.844876922435319 | GPSM2/HNRNPU/CHMP3/PKD1/RCC1/DYNC1H1 | 6 | FALSE | FALSE |
| robust_down | BP | GO:1902175 | regulation of oxidative stress-induced intrinsic apoptoti | 6/1829 | 36/10880 | 0.578456699625358 | 0.914632517081764 | 0.844876922435319 | MMP2/RACK1/ATF4/SIRT1/NONO/PPIA | 6 | FALSE | FALSE |
| robust_down | BP | GO:0019395 | fatty acid oxidation | 14/1829 | 85/10880 | 0.578857177261558 | 0.914704395715673 | 0.844943319155172 | IRS1/IRS2/HSD17B4/ACACB/ACADVL/HADHA/LONP2/F | 14 | FALSE | FALSE |
| robust_down | BP | GO:0030282 | bone mineralization | 14/1829 | 85/10880 | 0.578857177261558 | 0.914704395715673 | 0.844943319155172 | PTH1R/KLF10/RXRA/ATF4/LGR4/BMP2/RFLNB/SMAD3/ | 14 | FALSE | FALSE |
| robust_down | BP | GO:0015698 | inorganic anion transport | 13/1829 | 79/10880 | 0.580715056656639 | 0.917358886251276 | 0.847395361644881 | CLCN7/SLC5A6/ATF4/SLC4A7/SLC1A1/LRRC8A/SLC4A2/A | 13 | FALSE | FALSE |
| robust_down | BP | GO:0097485 | neuron projection guidance | 25/1829 | 152/10880 | 0.582077527619842 | 0.91884746056003 | 0.848770407969288 | PTCH1/CYFIP1/RPS6KA5/EPHB6/DVL1/NEO1/RAC1/YTH | 25 | FALSE | FALSE |
| robust_down | BP | GO:0046364 | monosaccharide biosynthetic process | 12/1829 | 73/10880 | 0.582840637576801 | 0.91884746056003 | 0.848770407969288 | EP300/ATF4/ENO1/CRTC2/FOXO1/SLC25A13/SIRT1/PCK | 12 | FALSE | FALSE |
| robust_down | BP | GO:0051310 | metaphase chromosome alignment | 12/1829 | 73/10880 | 0.582840637576801 | 0.91884746056003 | 0.848770407969288 | ZW10/SIRT1/RAB11A/HNRNPU/SEH1L/CHMP3/DCTN2/ | 12 | FALSE | FALSE |
| robust_down | BP | GO:1902106 | negative regulation of leukocyte differentiation | 12/1829 | 73/10880 | 0.582840637576801 | 0.91884746056003 | 0.848770407969288 | GATA2/RARA/ANXA1/MAFB/ZC3H12A/PRDM16/SLC4A2 | 12 | FALSE | FALSE |
| robust_down | BP | GO:0003205 | cardiac chamber development | 23/1829 | 140/10880 | 0.583884206428075 | 0.91884746056003 | 0.848770407969288 | HES1/MAML1/NACA/TEK/TGFBR3/BMP2/RARA/TBX3/T[illegible] | 23 | FALSE | FALSE |
| robust_down | BP | GO:0001778 | plasma membrane repair | 5/1829 | 30/10880 | 0.584153751367098 | 0.91884746056003 | 0.848770407969288 | AHNAK/SYT7/ANXA2/SYTL4/CHMP3 | 5 | FALSE | FALSE |
| robust_down | BP | GO:0002691 | regulation of cellular extravasation | 5/1829 | 30/10880 | 0.584153751367098 | 0.91884746056003 | 0.848770407969288 | ICAM1/LYVE1/IL1R1/IL27RA/BCR | 5 | FALSE | FALSE |
| robust_down | BP | GO:0006301 | postreplication repair | 5/1829 | 30/10880 | 0.584153751367098 | 0.91884746056003 | 0.848770407969288 | REV1/USP1/AKTIP/MAD2L2/WDR33 | 5 | FALSE | FALSE |
| robust_down | BP | GO:0009620 | response to fungus | 5/1829 | 30/10880 | 0.584153751367098 | 0.91884746056003 | 0.848770407969288 | MALT1/JAGN1/BCL10/TLR4/PLA2G5 | 5 | FALSE | FALSE |
| robust_down | BP | GO:0019748 | secondary metabolic process | 5/1829 | 30/10880 | 0.584153751367098 | 0.91884746056003 | 0.848770407969288 | AKR1C1/FMO2/CPT1A/PRKCE/AKR1C3 | 5 | FALSE | FALSE |
| robust_down | BP | GO:0042908 | xenobiotic transport | 5/1829 | 30/10880 | 0.584153751367098 | 0.91884746056003 | 0.848770407969288 | SLC43A3/SLC22A3/ABCB1/ABCC4/ABCG1 | 5 | FALSE | FALSE |
| robust_down | BP | GO:0045581 | negative regulation of T cell differentiation | 5/1829 | 30/10880 | 0.584153751367098 | 0.91884746056003 | 0.848770407969288 | ANXA1/ZC3H12A/SLC4A2/BCL6/ZBTB7B | 5 | FALSE | FALSE |
| robust_down | BP | GO:0045747 | positive regulation of Notch signaling pathway | 5/1829 | 30/10880 | 0.584153751367098 | 0.91884746056003 | 0.848770407969288 | TM2D3/HES1/TSPAN14/ZMIZ1/ACVRL1 | 5 | FALSE | FALSE |
| robust_down | BP | GO:0070873 | regulation of glycogen metabolic process | 5/1829 | 30/10880 | 0.584153751367098 | 0.91884746056003 | 0.848770407969288 | IRS1/IRS2/GSK3A/PPP1R3F/INPP5K | 5 | FALSE | FALSE |
| robust_down | BP | GO:0030317 | flagellated sperm motility | 11/1829 | 67/10880 | 0.585294249196111 | 0.918958338241183 | 0.848872829425195 | TTLL5/PLTP/APOB/CCNYL1/CFAP77/POC1B/ASH1L/VPS1 | 11 | FALSE | FALSE |
| robust_down | BP | GO:0048640 | negative regulation of developmental growth | 11/1829 | 67/10880 | 0.585294249196111 | 0.918958338241183 | 0.848872829425195 | PTCH1/PTPRS/RGMA/ULK1/RAI1/GSK3A/ARHGAP4/NT | 11 | FALSE | FALSE |
| robust_down | BP | GO:0051153 | regulation of striated muscle cell differentiation | 11/1829 | 67/10880 | 0.585294249196111 | 0.918958338241183 | 0.848872829425195 | MAML1/NACA/BMP2/MSX1/MMP14/GSK3A/ARRB2/XB[illegible] | 11 | FALSE | FALSE |
| robust_down | BP | GO:0071621 | granulocyte chemotaxis | 11/1829 | 67/10880 | 0.585294249196111 | 0.918958338241183 | 0.848872829425195 | CSF1/ANXA1/RAC1/DPP4/C3AR1/PTK2/CMKLR1/CCL2/P | 11 | FALSE | FALSE |
| robust_down | BP | GO:0097722 | sperm motility | 11/1829 | 67/10880 | 0.585294249196111 | 0.918958338241183 | 0.848872829425195 | TTLL5/PLTP/APOB/CCNYL1/CFAP77/POC1B/ASH1L/VPS1 | 11 | FALSE | FALSE |
| robust_down | BP | GO:2000106 | regulation of leukocyte apoptotic process | 11/1829 | 67/10880 | 0.585294249196111 | 0.918958338241183 | 0.848872829425195 | AXL/IRS2/ADA/ANXA1/BCL3/BCL10/SIRT1/TSC22D3/PI | 11 | FALSE | FALSE |
| robust_down | BP | GO:0008654 | phospholipid biosynthetic process | 36/1829 | 219/10880 | 0.587687044624832 | 0.921420920980547 | 0.851147600207142 | IP6K1/PIGH/INPP1/IMPA2/PIP4K2C/MTMR14/SERAC1/P | 36 | FALSE | FALSE |
| robust_down | BP | GO:0032787 | monocarboxylic acid metabolic process | 72/1829 | 436/10880 | 0.587796762808739 | 0.921420920980547 | 0.851147600207142 | SREBF1/IRS1/ACSM3/MCRIP2/NUPR1/IRS2/C3/ADH1B/ | 72 | FALSE | FALSE |
| robust_down | BP | GO:0045069 | regulation of viral genome replication | 10/1829 | 61/10880 | 0.588156716927563 | 0.921420920980547 | 0.851147600207142 | ILF3/TMEM39A/IFITM2/DDX5/INPP5K/PPIA/PABPC1/N | 10 | FALSE | FALSE |
| robust_down | BP | GO:0009952 | anterior/posterior pattern specification | 19/1829 | 116/10880 | 0.588555055884634 | 0.921420920980547 | 0.851147600207142 | SKI/CTNNBIP1/HES1/EP300/PBX1/SOX17/BMP2/TBX3/ | 19 | FALSE | FALSE |

| set | ONTOLOGY | ID | Description | GeneRatio | BgRatio | pvalue | p.adjust | qvalue | geneID | Count | contains_NPPA | contains_NPPB |
|---|---|---|---|---|---|---|---|---|---|---|---|---|
| robust_down | BP | GO:0045088 | regulation of innate immune response | 59/1829 | 358/10880 | 0.590032098618562 | 0.921420920980547 | 0.851147600207142 | SERPING1/PEPD/RELA/PTPRS/CREBBP/MCOLN1/BIRC2/ | 59 | FALSE | FALSE |
| robust_down | BP | GO:1903522 | regulation of blood circulation | 32/1829 | 195/10880 | 0.590121430957914 | 0.921420920980547 | 0.851147600207142 | SREBF1/MMP2/JUP/ADA/KCNIP2/EPAS1/CACNA1H/AKA | 32 | FALSE | FALSE |
| robust_down | BP | GO:0033077 | T cell differentiation in thymus | 9/1829 | 55/10880 | 0.591539209137036 | 0.921420920980547 | 0.851147600207142 | ZFP36L2/ADA/MAFB/NFATC3/SOS1/EGR3/LIG4/CLPTM | 9 | FALSE | FALSE |
| robust_down | BP | GO:0090307 | mitotic spindle assembly | 9/1829 | 55/10880 | 0.591539209137036 | 0.921420920980547 | 0.851147600207142 | STAG1/STAG2/SMC3/RAB11A/HNRNPU/CHMP3/FLNA/R | 9 | FALSE | FALSE |
| robust_down | BP | GO:0097009 | energy homeostasis | 9/1829 | 55/10880 | 0.591539209137036 | 0.921420920980547 | 0.851147600207142 | CREBBP/ACACB/FOXO1/TSKU/SIRT1/FMO2/MEX3C/SUV | 9 | FALSE | FALSE |
| robust_down | BP | GO:0000470 | maturation of LSU-rRNA | 4/1829 | 24/10880 | 0.592048257202909 | 0.921420920980547 | 0.851147600207142 | PAK1IP1/FTSJ3/RPL7L1/WDR12 | 4 | FALSE | FALSE |
| robust_down | BP | GO:0000578 | embryonic axis specification | 4/1829 | 24/10880 | 0.592048257202909 | 0.921420920980547 | 0.851147600207142 | PTCH1/TBX3/PCSK6/SMAD4 | 4 | FALSE | FALSE |
| robust_down | BP | GO:0002026 | regulation of the force of heart contraction | 4/1829 | 24/10880 | 0.592048257202909 | 0.921420920980547 | 0.851147600207142 | MYH6/ATP2A2/ATP1A1/RYR2 | 4 | FALSE | FALSE |
| robust_down | BP | GO:0007064 | mitotic sister chromatid cohesion | 4/1829 | 24/10880 | 0.592048257202909 | 0.921420920980547 | 0.851147600207142 | STAG1/STAG2/SMC3/NSMCE2 | 4 | FALSE | FALSE |
| robust_down | BP | GO:0009309 | amine biosynthetic process | 4/1829 | 24/10880 | 0.592048257202909 | 0.921420920980547 | 0.851147600207142 | NR4A2/SAT1/AMD1/PNMT | 4 | FALSE | FALSE |
| robust_down | BP | GO:0015012 | heparan sulfate proteoglycan biosynthetic process | 4/1829 | 24/10880 | 0.592048257202909 | 0.921420920980547 | 0.851147600207142 | HS6ST1/HS3ST3B1/DSE/TM9SF2 | 4 | FALSE | FALSE |
| robust_down | BP | GO:0021515 | cell differentiation in spinal cord | 4/1829 | 24/10880 | 0.592048257202909 | 0.921420920980547 | 0.851147600207142 | GATA2/PTCH1/CLN8/NFE2L1 | 4 | FALSE | FALSE |
| robust_down | BP | GO:0031468 | nuclear membrane reassembly | 4/1829 | 24/10880 | 0.592048257202909 | 0.921420920980547 | 0.851147600207142 | ANKLE2/UBXN2A/CHMP3/RCC1 | 4 | FALSE | FALSE |
| robust_down | BP | GO:0038094 | Fc-gamma receptor signaling pathway | 4/1829 | 24/10880 | 0.592048257202909 | 0.921420920980547 | 0.851147600207142 | PRKCD/YES1/PTK2/PRKCE | 4 | FALSE | FALSE |
| robust_down | BP | GO:0042401 | biogenic amine biosynthetic process | 4/1829 | 24/10880 | 0.592048257202909 | 0.921420920980547 | 0.851147600207142 | NR4A2/SAT1/AMD1/PNMT | 4 | FALSE | FALSE |
| robust_down | BP | GO:0044060 | regulation of endocrine process | 4/1829 | 24/10880 | 0.592048257202909 | 0.921420920980547 | 0.851147600207142 | AGTR1/RAB8B/SMAD4/KDM5B | 4 | FALSE | FALSE |
| robust_down | BP | GO:0045745 | positive regulation of G protein-coupled receptor signal | 4/1829 | 24/10880 | 0.592048257202909 | 0.921420920980547 | 0.851147600207142 | C3/PPP3CA/PKD2/GSK3A | 4 | FALSE | FALSE |
| robust_down | BP | GO:0046685 | response to arsenic-containing substance | 4/1829 | 24/10880 | 0.592048257202909 | 0.921420920980547 | 0.851147600207142 | SERPINF1/MKNK2/ZC3H12A/DAXX | 4 | FALSE | FALSE |
| robust_down | BP | GO:0071108 | protein K48-linked deubiquitination | 4/1829 | 24/10880 | 0.592048257202909 | 0.921420920980547 | 0.851147600207142 | CREBBP/UBXN1/USP25/OTUD4 | 4 | FALSE | FALSE |
| robust_down | BP | GO:0071549 | cellular response to dexamethasone stimulus | 4/1829 | 24/10880 | 0.592048257202909 | 0.921420920980547 | 0.851147600207142 | SERPINF1/PCK2/ERRFI1/ABCB1 | 4 | FALSE | FALSE |
| robust_down | BP | GO:0090022 | regulation of neutrophil chemotaxis | 4/1829 | 24/10880 | 0.592048257202909 | 0.921420920980547 | 0.851147600207142 | RAC1/DPP4/C3AR1/NCKAP1L | 4 | FALSE | FALSE |
| robust_down | BP | GO:1900227 | positive regulation of NLRP3 inflammasome complex as | 4/1829 | 24/10880 | 0.592048257202909 | 0.921420920980547 | 0.851147600207142 | TLR4/PRKD1/MAVS/CD36 | 4 | FALSE | FALSE |
| robust_down | BP | GO:1903715 | regulation of aerobic respiration | 4/1829 | 24/10880 | 0.592048257202909 | 0.921420920980547 | 0.851147600207142 | NUPR1/TMEM135/SLC25A33/RHOA | 4 | FALSE | FALSE |
| robust_down | BP | GO:1904752 | regulation of vascular associated smooth muscle cell mig | 4/1829 | 24/10880 | 0.592048257202909 | 0.921420920980547 | 0.851147600207142 | GNA12/ADAMTS1/XBP1/PDGFB | 4 | FALSE | FALSE |
| robust_down | BP | GO:1990542 | mitochondrial transmembrane transport | 4/1829 | 24/10880 | 0.592048257202909 | 0.921420920980547 | 0.851147600207142 | SLC25A20/CPT1A/SLC25A32/VDAC2 | 4 | FALSE | FALSE |
| robust_down | BP | GO:1902903 | regulation of supramolecular fiber organization | 51/1829 | 310/10880 | 0.59223735256682 | 0.921436919618606 | 0.851162378689029 | GSN/WASF2/EPS8/CDC42EP2/CYFIP1/CORO2B/LPAR1/A | 51 | FALSE | FALSE |
| robust_down | BP | GO:0007040 | lysosome organization | 16/1829 | 98/10880 | 0.593406942553172 | 0.922421108590194 | 0.852071507255836 | MYO7A/ATP6V0A1/MCOLN1/SYT7/MBTPS1/YWHAZ/CLN | 16 | FALSE | FALSE |
| robust_down | BP | GO:0050680 | negative regulation of epithelial cell proliferation | 16/1829 | 98/10880 | 0.593406942553172 | 0.922421108590194 | 0.852071507255836 | NUPR1/PTCH1/CD109/LIMS2/TGFBR3/SERPINF1/MMRN | 16 | FALSE | FALSE |
| robust_down | BP | GO:0080171 | lytic vacuole organization | 16/1829 | 98/10880 | 0.593406942553172 | 0.922421108590194 | 0.852071507255836 | MYO7A/ATP6V0A1/MCOLN1/SYT7/MBTPS1/YWHAZ/CLN | 16 | FALSE | FALSE |
| robust_down | BP | GO:0000375 | RNA splicing, via transesterification reactions | 46/1829 | 280/10880 | 0.594091719193173 | 0.923040549117606 | 0.852643705375471 | CWF19L2/ILF3/CDK13/PTBP1/PRPF8/PUF60/RBM19/N | 46 | FALSE | FALSE |
| robust_down | BP | GO:0031334 | positive regulation of protein-containing complex assem | 27/1829 | 165/10880 | 0.594163691329924 | 0.923040549117606 | 0.852643705375471 | RACK1/CDC42EP2/TPPP/BAIAP2/UNC13B/CDK5RAP2/TR | 27 | FALSE | FALSE |
| robust_down | BP | GO:0035966 | response to topologically incorrect protein | 26/1829 | 159/10880 | 0.595148100803522 | 0.923878510537712 | 0.853417758618185 | RACK1/TOR1B/RXRA/PARP6/UFD1/ATF4/RARA/NCOA3/ | 26 | FALSE | FALSE |
| robust_down | BP | GO:0042147 | retrograde transport, endosome to Golgi | 15/1829 | 92/10880 | 0.595392993305677 | 0.923878510537712 | 0.853417758618185 | STX5/RBSN/TMEM87A/HEATR5B/TBC1D10A/TBC1D5/AN | 15 | FALSE | FALSE |
| robust_down | BP | GO:0051208 | sequestering of calcium ion | 15/1829 | 92/10880 | 0.595392993305677 | 0.923878510537712 | 0.853417758618185 | MCOLN1/NGF/PKD2/PSEN1/ITPR2/PDPK1/JPH1/F2RL3/[illegible] | 15 | FALSE | FALSE |
| robust_down | BP | GO:0030042 | actin filament depolymerization | 8/1829 | 49/10880 | 0.595599536581851 | 0.923878510537712 | 0.853417758618185 | GSN/EPS8/TMOD3/TMOD1/SPTBN1/TRIOBP/ADD1/FLII | 8 | FALSE | FALSE |
| robust_down | BP | GO:0045815 | transcription initiation-coupled chromatin remodeling | 8/1829 | 49/10880 | 0.595599536581851 | 0.923878510537712 | 0.853417758618185 | KDM1A/EP300/TET3/EGR1/RBBP5/GLYR1/PHF2/ARID1B | 8 | FALSE | FALSE |
| robust_down | BP | GO:0051209 | release of sequestered calcium ion into cytosol | 14/1829 | 86/10880 | 0.597617297628417 | 0.925250904249029 | 0.854685485003954 | MCOLN1/NGF/PKD2/ITPR2/PDPK1/JPH1/F2RL3/PRKCE/[illegible] | 14 | FALSE | FALSE |
| robust_down | BP | GO:0090066 | regulation of anatomical structure size | 59/1829 | 359/10880 | 0.599333440158945 | 0.925250904249029 | 0.854685485003954 | GSN/ASXL1/MMP2/KDM1A/EPS8/CDC42EP2/CYFIP1/PT | 59 | FALSE | FALSE |
| robust_down | BP | GO:0006637 | acyl-CoA metabolic process | 13/1829 | 80/10880 | 0.600124758844596 | 0.925250904249029 | 0.854685485003954 | ACSM3/HSD17B4/ACACB/ACSL1/ACSS1/FASN/GPAT4/F | 13 | FALSE | FALSE |
| robust_down | BP | GO:0014020 | primary neural tube formation | 13/1829 | 80/10880 | 0.600124758844596 | 0.925250904249029 | 0.854685485003954 | BRD2/PTCH1/SKI/CECR2/RGMA/RARA/BCL10/IFT122/M | 13 | FALSE | FALSE |
| robust_down | BP | GO:0035383 | thioester metabolic process | 13/1829 | 80/10880 | 0.600124758844596 | 0.925250904249029 | 0.854685485003954 | ACSM3/HSD17B4/ACACB/ACSL1/ACSS1/FASN/GPAT4/F | 13 | FALSE | FALSE |
| robust_down | BP | GO:0001706 | endoderm formation | 7/1829 | 43/10880 | 0.60057056932102 | 0.925250904249029 | 0.854685485003954 | MMP2/EP300/SOX17/DUSP1/MMP14/LAMB1/ITGA5 | 7 | FALSE | FALSE |
| robust_down | BP | GO:0002228 | natural killer cell mediated immunity | 7/1829 | 43/10880 | 0.60057056932102 | 0.925250904249029 | 0.854685485003954 | LYST/ARRB2/SERPINB9/PIK3CB/NECTIN2/TUBB4B/TUBB | 7 | FALSE | FALSE |
| robust_down | BP | GO:0002820 | negative regulation of adaptive immune response | 7/1829 | 43/10880 | 0.60057056932102 | 0.925250904249029 | 0.854685485003954 | ZC3H12A/IL27RA/IL1RL1/BCL6/NCKAP1L/ZBTB7B/ZDHH | 7 | FALSE | FALSE |
| robust_down | BP | GO:0018279 | protein N-linked glycosylation via asparagine | 7/1829 | 43/10880 | 0.60057056932102 | 0.925250904249029 | 0.854685485003954 | MGAT1/ALG12/MPDU1/ALG5/ALG8/RPN1/ALG11 | 7 | FALSE | FALSE |
| robust_down | BP | GO:0032722 | positive regulation of chemokine production | 7/1829 | 43/10880 | 0.60057056932102 | 0.925250904249029 | 0.854685485003954 | EGR1/IL1RL1/TLR4/SELENOK/TICAM1/MAVS/ADAM17 | 7 | FALSE | FALSE |
| robust_down | BP | GO:0034332 | adherens junction organization | 7/1829 | 43/10880 | 0.60057056932102 | 0.925250904249029 | 0.854685485003954 | PTPN23/CDH19/PLEC/DLG5/ACTB/ADD1/DSP | 7 | FALSE | FALSE |
| robust_down | BP | GO:0043299 | leukocyte degranulation | 7/1829 | 43/10880 | 0.60057056932102 | 0.925250904249029 | 0.854685485003954 | GATA2/ANXA3/PDPK1/STXBP3/VAMP8/BCR/NCKAP1L | 7 | FALSE | FALSE |
| robust_down | BP | GO:0048662 | negative regulation of smooth muscle cell proliferation | 7/1829 | 43/10880 | 0.60057056932102 | 0.925250904249029 | 0.854685485003954 | KLF4/CTNNBIP1/BMP2/APOD/NDRG2/PPARG/GNA12 | 7 | FALSE | FALSE |
| robust_down | BP | GO:0086009 | membrane repolarization | 7/1829 | 43/10880 | 0.60057056932102 | 0.925250904249029 | 0.854685485003954 | KCNIP2/AKAP9/YWHAE/KCNJ8/ATP1A1/FLNA/KCND3 | 7 | FALSE | FALSE |
| robust_down | BP | GO:0090148 | membrane fission | 7/1829 | 43/10880 | 0.60057056932102 | 0.925250904249029 | 0.854685485003954 | HGS/VPS37C/UBAP1/CORO1C/CHMP3/EXOC3/STAM2 | 7 | FALSE | FALSE |
| robust_down | BP | GO:0002695 | negative regulation of leukocyte activation | 20/1829 | 123/10880 | 0.602883577211342 | 0.925250904249029 | 0.854685485003954 | AXL/LRRC32/ANXA1/VSIR/PKN1/ZC3H12A/LDLR/DLG5/ | 20 | FALSE | FALSE |
| robust_down | BP | GO:2000278 | regulation of DNA biosynthetic process | 12/1829 | 74/10880 | 0.602972871030875 | 0.925250904249029 | 0.854685485003954 | JADE3/JADE2/PDGFRB/DUSP1/USP1/JADE1/TCP1/HNRN | 12 | FALSE | FALSE |
| robust_down | BP | GO:0034655 | nucleobase-containing compound catabolic process | 76/1829 | 462/10880 | 0.603832645030497 | 0.925250904249029 | 0.854685485003954 | MGAT1/ZFP36L2/NUPR1/DPYD/EP300/CECR2/ADA/TNF[illegible] | 76 | FALSE | FALSE |
| robust_down | BP | GO:0001946 | lymphangiogenesis | 3/1829 | 18/10880 | 0.603846068501743 | 0.925250904249029 | 0.854685485003954 | SOX18/ACVRL1/EPHA2 | 3 | FALSE | FALSE |
| robust_down | BP | GO:0002320 | lymphoid progenitor cell differentiation | 3/1829 | 18/10880 | 0.603846068501743 | 0.925250904249029 | 0.854685485003954 | HES1/SOS1/LIG4 | 3 | FALSE | FALSE |
| robust_down | BP | GO:0003323 | type B pancreatic cell development | 3/1829 | 18/10880 | 0.603846068501743 | 0.925250904249029 | 0.854685485003954 | RHEB/PDPK1/GSK3A | 3 | FALSE | FALSE |
| robust_down | BP | GO:0006415 | translational termination | 3/1829 | 18/10880 | 0.603846068501743 | 0.925250904249029 | 0.854685485003954 | EIF5AL1/EIF5A/MTRF1L | 3 | FALSE | FALSE |
| robust_down | BP | GO:0006517 | protein deglycosylation | 3/1829 | 18/10880 | 0.603846068501743 | 0.925250904249029 | 0.854685485003954 | MAN1A1/MAN2B1/EDEM2 | 3 | FALSE | FALSE |
| robust_down | BP | GO:0009301 | snRNA transcription | 3/1829 | 18/10880 | 0.603846068501743 | 0.925250904249029 | 0.854685485003954 | POLR3B/ICE1/ELL | 3 | FALSE | FALSE |
| robust_down | BP | GO:0010968 | regulation of microtubule nucleation | 3/1829 | 18/10880 | 0.603846068501743 | 0.925250904249029 | 0.854685485003954 | MECP2/HAUS2/GIT1 | 3 | FALSE | FALSE |
| robust_down | BP | GO:0032727 | positive regulation of interferon-alpha production | 3/1829 | 18/10880 | 0.603846068501743 | 0.925250904249029 | 0.854685485003954 | DHX9/TLR4/MAVS | 3 | FALSE | FALSE |

| set | ONTOLOGY | ID | Description | GeneRatio | BgRatio | pvalue | p.adjust | qvalue | geneID | Count | contains_NPPA | contains_NPPB |
|---|---|---|---|---|---|---|---|---|---|---|---|---|
| robust_down | BP | GO:0035372 | protein localization to microtubule | 3/1829 | 18/10880 | 0.603846068501743 | 0.925250904249029 | 0.854685485003954 | DVL1/HNRNPU/CHAMP1 | 3 | FALSE | FALSE |
| robust_down | BP | GO:0042308 | negative regulation of protein import into nucleus | 3/1829 | 18/10880 | 0.603846068501743 | 0.925250904249029 | 0.854685485003954 | APOD/NFKBIA/CD36 | 3 | FALSE | FALSE |
| robust_down | BP | GO:0042659 | regulation of cell fate specification | 3/1829 | 18/10880 | 0.603846068501743 | 0.925250904249029 | 0.854685485003954 | SOX17/MTA2/MBD3 | 3 | FALSE | FALSE |
| robust_down | BP | GO:0045589 | regulation of regulatory T cell differentiation | 3/1829 | 18/10880 | 0.603846068501743 | 0.925250904249029 | 0.854685485003954 | VSIR/FOXO3/BCL6 | 3 | FALSE | FALSE |
| robust_down | BP | GO:0050732 | negative regulation of peptidyl-tyrosine phosphorylation | 3/1829 | 18/10880 | 0.603846068501743 | 0.925250904249029 | 0.854685485003954 | GPRC5A/ZFYVE28/ERRFI1 | 3 | FALSE | FALSE |
| robust_down | BP | GO:0051438 | regulation of ubiquitin-protein transferase activity | 3/1829 | 18/10880 | 0.603846068501743 | 0.925250904249029 | 0.854685485003954 | RPS2/RPL5/MAD2L2 | 3 | FALSE | FALSE |
| robust_down | BP | GO:0051900 | regulation of mitochondrial depolarization | 3/1829 | 18/10880 | 0.603846068501743 | 0.925250904249029 | 0.854685485003954 | DCN/RACK1/GOT1 | 3 | FALSE | FALSE |
| robust_down | BP | GO:0070861 | regulation of protein exit from endoplasmic reticulum | 3/1829 | 18/10880 | 0.603846068501743 | 0.925250904249029 | 0.854685485003954 | EDEM2/TM9SF4/BCAP31 | 3 | FALSE | FALSE |
| robust_down | BP | GO:0090023 | positive regulation of neutrophil chemotaxis | 3/1829 | 18/10880 | 0.603846068501743 | 0.925250904249029 | 0.854685485003954 | RAC1/C3AR1/NCKAP1L | 3 | FALSE | FALSE |
| robust_down | BP | GO:0090183 | regulation of kidney development | 3/1829 | 18/10880 | 0.603846068501743 | 0.925250904249029 | 0.854685485003954 | LGR4/PPP3CA/OSR1 | 3 | FALSE | FALSE |
| robust_down | BP | GO:0106070 | regulation of adenylate cyclase-activating G protein-cou | 3/1829 | 18/10880 | 0.603846068501743 | 0.925250904249029 | 0.854685485003954 | RACK1/PDE4A/GSK3A | 3 | FALSE | FALSE |
| robust_down | BP | GO:1905709 | negative regulation of membrane permeability | 3/1829 | 18/10880 | 0.603846068501743 | 0.925250904249029 | 0.854685485003954 | SLC25A4/ACAA2/BNIP3 | 3 | FALSE | FALSE |
| robust_down | BP | GO:2000042 | negative regulation of double-strand break repair via | 3/1829 | 18/10880 | 0.603846068501743 | 0.925250904249029 | 0.854685485003954 | RIF1/MAD2L2/TP53BP1 | 3 | FALSE | FALSE |
| robust_down | BP | GO:2000463 | positive regulation of excitatory postsynaptic potential | 3/1829 | 18/10880 | 0.603846068501743 | 0.925250904249029 | 0.854685485003954 | NLGN2/BAIAP2/DVL1 | 3 | FALSE | FALSE |
| robust_down | BP | GO:2000641 | regulation of early endosome to late endosome transpor | 3/1829 | 18/10880 | 0.603846068501743 | 0.925250904249029 | 0.854685485003954 | PTPN23/EZR/CHMP3 | 3 | FALSE | FALSE |
| robust_down | BP | GO:0006094 | gluconeogenesis | 11/1829 | 68/10880 | 0.606236624290132 | 0.925805065884455 | 0.855197382808074 | EP300/ATF4/ENO1/CRTC2/FOXO1/SLC25A13/SIRT1/PCK | 11 | FALSE | FALSE |
| robust_down | BP | GO:0048488 | synaptic vesicle endocytosis | 11/1829 | 68/10880 | 0.606236624290132 | 0.925805065884455 | 0.855197382808074 | AP2A2/RAC1/SYT7/STON1/AP3S2/ITSN2/ACTB/SNX9/FC | 11 | FALSE | FALSE |
| robust_down | BP | GO:0071677 | positive regulation of mononuclear cell migration | 11/1829 | 68/10880 | 0.606236624290132 | 0.925805065884455 | 0.855197382808074 | CSF1/ABL2/MMP14/CREB3/C3AR1/PTK2/CMKLR1/CCL2 | 11 | FALSE | FALSE |
| robust_down | BP | GO:0046474 | glycerophospholipid biosynthetic process | 28/1829 | 172/10880 | 0.606483858750225 | 0.925805065884455 | 0.855197382808074 | IP6K1/PIGH/INPP1/IMPA2/PIP4K2C/MTMR14/PIK3R4/G | 28 | FALSE | FALSE |
| robust_down | BP | GO:0006778 | porphyrin-containing compound metabolic process | 6/1829 | 37/10880 | 0.606813065346101 | 0.925805065884455 | 0.855197382808074 | ABCB7/HMBS/NFE2L1/SLC11A2/HMOX2/ALAS1 | 6 | FALSE | FALSE |
| robust_down | BP | GO:0008608 | attachment of spindle microtubules to kinetochore | 6/1829 | 37/10880 | 0.606813065346101 | 0.925805065884455 | 0.855197382808074 | ZW10/SIRT1/HNRNPU/SEH1L/SPC24/CHAMP1 | 6 | FALSE | FALSE |
| robust_down | BP | GO:0032729 | positive regulation of type II interferon production | 6/1829 | 37/10880 | 0.606813065346101 | 0.925805065884455 | 0.855197382808074 | BCL3/IL1R1/IL18R1/IL27RA/CD14/TLR4 | 6 | FALSE | FALSE |
| robust_down | BP | GO:0035987 | endodermal cell differentiation | 6/1829 | 37/10880 | 0.606813065346101 | 0.925805065884455 | 0.855197382808074 | MMP2/EP300/SOX17/MMP14/LAMB1/ITGA5 | 6 | FALSE | FALSE |
| robust_down | BP | GO:0051965 | positive regulation of synapse assembly | 6/1829 | 37/10880 | 0.606813065346101 | 0.925805065884455 | 0.855197382808074 | CLSTN2/NLGN2/TPBG/DLG5/ADNP/CBLN1 | 6 | FALSE | FALSE |
| robust_down | BP | GO:1902991 | regulation of amyloid precursor protein catabolic proces | 6/1829 | 37/10880 | 0.606813065346101 | 0.925805065884455 | 0.855197382808074 | RELA/SP1/FLOT2/GSK3A/SPON1/ABCG1 | 6 | FALSE | FALSE |
| robust_down | BP | GO:1903115 | regulation of actin filament-based movement | 6/1829 | 37/10880 | 0.606813065346101 | 0.925805065884455 | 0.855197382808074 | JUP/AKAP9/ATP2A2/DSG2/DSP/RYR2 | 6 | FALSE | FALSE |
| robust_down | BP | GO:2000772 | regulation of cellular senescence | 6/1829 | 37/10880 | 0.606813065346101 | 0.925805065884455 | 0.855197382808074 | MORC3/SIRT1/AKT3/BCL6/SUV39H1/RBL1 | 6 | FALSE | FALSE |
| robust_down | BP | GO:0002687 | positive regulation of leukocyte migration | 17/1829 | 105/10880 | 0.608479403053549 | 0.925805065884455 | 0.855197382808074 | ICAM1/CSF1/LYVE1/RAC1/ABL2/MMP14/IL1R1/CREB3/ | 17 | FALSE | FALSE |
| robust_down | BP | GO:0007224 | smoothened signaling pathway | 17/1829 | 105/10880 | 0.608479403053549 | 0.925805065884455 | 0.855197382808074 | GAS1/RACK1/WDR19/PTCH1/HES1/CREBBP/GPR161/EV | 17 | FALSE | FALSE |
| robust_down | BP | GO:0070936 | protein K48-linked ubiquitination | 17/1829 | 105/10880 | 0.608479403053549 | 0.925805065884455 | 0.855197382808074 | KBTBD2/BIRC2/FOXO4/KEAP1/TOPORS/UBE2E3/ANAPC5 | 17 | FALSE | FALSE |
| robust_down | BP | GO:0016236 | macroautophagy | 58/1829 | 354/10880 | 0.608940655424744 | 0.925805065884455 | 0.855197382808074 | DCN/SREBF1/SNX30/NUPR1/AUP1/TOM1/ATP6V0A1/M | 58 | FALSE | FALSE |
| robust_down | BP | GO:0043279 | response to alkaloid | 10/1829 | 62/10880 | 0.610015960554776 | 0.925805065884455 | 0.855197382808074 | RELA/PTCH1/HES1/SOX17/SLC1A1/CPT1A/GPRIN3/ABC[illegible] | 10 | FALSE | FALSE |
| robust_down | BP | GO:0097194 | execution phase of apoptosis | 10/1829 | 62/10880 | 0.610015960554776 | 0.925805065884455 | 0.855197382808074 | CECR2/RIPK1/NFKBIZ/MADD/STK24/ZC3H12A/NPR2/EN | 10 | FALSE | FALSE |
| robust_down | BP | GO:0030198 | extracellular matrix organization | 37/1829 | 227/10880 | 0.610334482173768 | 0.925805065884455 | 0.855197382808074 | TIMP3/MMP2/ADAMTS5/FBLN5/VIT/ADAM15/TNFRSF1 | 37 | FALSE | FALSE |
| robust_down | BP | GO:0043062 | extracellular structure organization | 37/1829 | 227/10880 | 0.610334482173768 | 0.925805065884455 | 0.855197382808074 | TIMP3/MMP2/ADAMTS5/FBLN5/VIT/ADAM15/TNFRSF1 | 37 | FALSE | FALSE |
| robust_down | BP | GO:0045229 | external encapsulating structure organization | 37/1829 | 227/10880 | 0.610334482173768 | 0.925805065884455 | 0.855197382808074 | TIMP3/MMP2/ADAMTS5/FBLN5/VIT/ADAM15/TNFRSF1 | 37 | FALSE | FALSE |
| robust_down | BP | GO:0051054 | positive regulation of DNA metabolic process | 37/1829 | 227/10880 | 0.610334482173768 | 0.925805065884455 | 0.855197382808074 | BRPF3/KLF4/STAT6/EGFR/WRN/CREBBP/PDGFRB/EPC1 | 37 | FALSE | FALSE |
| robust_down | BP | GO:0046785 | microtubule polymerization | 15/1829 | 93/10880 | 0.613222606900992 | 0.925805065884455 | 0.855197382808074 | SSNA1/TPPP/CDK5RAP2/AKAP9/RAC1/MECP2/NEDD1/P | 15 | FALSE | FALSE |
| robust_down | BP | GO:0050821 | protein stabilization | 33/1829 | 203/10880 | 0.613871661187867 | 0.925805065884455 | 0.855197382808074 | TMEM88/MORC3/CREBBP/EP300/BAG1/TNIP2/HCFC1/S | 33 | FALSE | FALSE |
| robust_down | BP | GO:0044380 | protein localization to cytoskeleton | 9/1829 | 56/10880 | 0.614447508727425 | 0.925805065884455 | 0.855197382808074 | DVL1/CEP250/MCPH1/RAB11A/HNRNPU/PCM1/DCTN2/ | 9 | FALSE | FALSE |
| robust_down | BP | GO:0001895 | retina homeostasis | 5/1829 | 31/10880 | 0.614922252338866 | 0.925805065884455 | 0.855197382808074 | DRAM2/CLN8/TUB/POC1B/NPHP4 | 5 | FALSE | FALSE |
| robust_down | BP | GO:0006622 | protein targeting to lysosome | 5/1829 | 31/10880 | 0.614922252338866 | 0.925805065884455 | 0.855197382808074 | SNX16/HGS/PIK3R4/VPS53/VPS54 | 5 | FALSE | FALSE |
| robust_down | BP | GO:0006693 | prostaglandin metabolic process | 5/1829 | 31/10880 | 0.614922252338866 | 0.925805065884455 | 0.855197382808074 | AKR1C1/SIRT1/AKR1C3/ACOX1/TNFRSF1A | 5 | FALSE | FALSE |
| robust_down | BP | GO:0036297 | interstrand cross-link repair | 5/1829 | 31/10880 | 0.614922252338866 | 0.925805065884455 | 0.855197382808074 | ERCC6L2/DCLRE1A/MCM8/MCM9/RFWD3 | 5 | FALSE | FALSE |
| robust_down | BP | GO:1900271 | regulation of long-term synaptic potentiation | 5/1829 | 31/10880 | 0.614922252338866 | 0.925805065884455 | 0.855197382808074 | YTHDF1/ADCY1/FAM107A/ZDHHC2/EIF2AK4 | 5 | FALSE | FALSE |
| robust_down | BP | GO:1902003 | regulation of amyloid-beta formation | 5/1829 | 31/10880 | 0.614922252338866 | 0.925805065884455 | 0.855197382808074 | RELA/SP1/GSK3A/SPON1/ABCG1 | 5 | FALSE | FALSE |
| robust_down | BP | GO:0048863 | stem cell differentiation | 31/1829 | 191/10880 | 0.615947730433815 | 0.925805065884455 | 0.855197382808074 | ZFP36L2/SOX18/CDK13/HES1/FOXO4/LAMA5/SETD1A/ | 31 | FALSE | FALSE |
| robust_down | BP | GO:0001841 | neural tube formation | 14/1829 | 87/10880 | 0.616002007026289 | 0.925805065884455 | 0.855197382808074 | BRD2/PTCH1/SKI/CECR2/RGMA/RARA/BCL10/IFT122/M | 14 | FALSE | FALSE |
| robust_down | BP | GO:0006664 | glycolipid metabolic process | 14/1829 | 87/10880 | 0.616002007026289 | 0.925805065884455 | 0.855197382808074 | PIGH/ST6GALNAC3/FUT1/GLA/B4GALT3/PRKCD/NAGA/ | 14 | FALSE | FALSE |
| robust_down | BP | GO:0045860 | positive regulation of protein kinase activity | 14/1829 | 87/10880 | 0.616002007026289 | 0.925805065884455 | 0.855197382808074 | SASH1/PDGFRB/SIRT1/XRCC5/MAP3K4/PTK2/TAB2/PDG | 14 | FALSE | FALSE |
| robust_down | BP | GO:0048259 | regulation of receptor-mediated endocytosis | 14/1829 | 87/10880 | 0.616002007026289 | 0.925805065884455 | 0.855197382808074 | C3/LPAR1/RAC1/ANXA2/VAC14/RNF220/TBC1D5/FMR1/ | 14 | FALSE | FALSE |
| robust_down | BP | GO:0051283 | negative regulation of sequestering of calcium ion | 14/1829 | 87/10880 | 0.616002007026289 | 0.925805065884455 | 0.855197382808074 | MCOLN1/NGF/PKD2/ITPR2/PDPK1/JPH1/F2RL3/PRKCE/[illegible] | 14 | FALSE | FALSE |
| robust_down | BP | GO:1903509 | liposaccharide metabolic process | 14/1829 | 87/10880 | 0.616002007026289 | 0.925805065884455 | 0.855197382808074 | PIGH/ST6GALNAC3/FUT1/GLA/B4GALT3/PRKCD/NAGA/ | 14 | FALSE | FALSE |
| robust_down | BP | GO:2001252 | positive regulation of chromosome organization | 14/1829 | 87/10880 | 0.616002007026289 | 0.925805065884455 | 0.855197382808074 | KLF4/HNRNPA2B1/CDK2/NSMCE2/MAPKAPK5/MAP3K4/ | 14 | FALSE | FALSE |
| robust_down | BP | GO:0048565 | digestive tract development | 13/1829 | 81/10880 | 0.619120049090413 | 0.925805065884455 | 0.855197382808074 | EGFR/HES1/ADA/LGR4/SOX17/PDGFRA/SMAD3/BBS7/N | 13 | FALSE | FALSE |
| robust_down | BP | GO:0050435 | amyloid-beta metabolic process | 8/1829 | 50/10880 | 0.619723836707966 | 0.925805065884455 | 0.855197382808074 | RELA/SP1/LDLR/PSEN1/GSK3A/SPON1/CD36/ABCG1 | 8 | FALSE | FALSE |
| robust_down | BP | GO:0051898 | negative regulation of phosphatidylinositol 3-kinase/pro | 8/1829 | 50/10880 | 0.619723836707966 | 0.925805065884455 | 0.855197382808074 | KLF4/RACK1/SIRT1/HYAL2/ARRB2/PIK3CB/INPP5K/PHLD | 8 | FALSE | FALSE |
| robust_down | BP | GO:1903828 | negative regulation of protein localization | 27/1829 | 167/10880 | 0.620898801469607 | 0.925805065884455 | 0.855197382808074 | PID1/SREBF1/IRS1/PIM3/MCOLN1/NACA/JAGN1/WNK3 | 27 | FALSE | FALSE |
| robust_down | BP | GO:0002831 | regulation of response to biotic stimulus | 69/1829 | 422/10880 | 0.622417638384577 | 0.925805065884455 | 0.855197382808074 | SERPING1/PEPD/RELA/SASH1/PTPRS/CREBBP/MCOLN1/ | 69 | FALSE | FALSE |
| robust_down | BP | GO:0019080 | viral gene expression | 12/1829 | 75/10880 | 0.622644011758661 | 0.925805065884455 | 0.855197382808074 | MGAT1/PTBP1/EIF3B/ST6GALNAC3/EDEM2/FURIN/ZFP3 | 12 | FALSE | FALSE |
| robust_down | BP | GO:0007051 | spindle organization | 25/1829 | 155/10880 | 0.623876712799763 | 0.925805065884455 | 0.855197382808074 | GPSM2/STAG1/TPPP/STAG2/CCDC69/TACC1/SUN2/PCN | 25 | FALSE | FALSE |
| robust_down | BP | GO:0000722 | telomere maintenance via recombination | 2/1829 | 12/10880 | 0.62389910731995 | 0.925805065884455 | 0.855197382808074 | NSMCE2/RAD50 | 2 | FALSE | FALSE |

| set | ONTOLOGY | ID | Description | GeneRatio | BgRatio | pvalue | p.adjust | qvalue | geneID | Count | contains_NPPA | contains_NPPB |
|---|---|---|---|---|---|---|---|---|---|---|---|---|
| robust_down | BP | GO:0002921 | negative regulation of humoral immune response | 2/1829 | 12/10880 | 0.62389910731995 | 0.925805065884455 | 0.855197382808074 | SERPING1/CD55 | 2 | FALSE | FALSE |
| robust_down | BP | GO:0006071 | glycerol metabolic process | 2/1829 | 12/10880 | 0.62389910731995 | 0.925805065884455 | 0.855197382808074 | PCK2/GOT1 | 2 | FALSE | FALSE |
| robust_down | BP | GO:0006595 | polyamine metabolic process | 2/1829 | 12/10880 | 0.62389910731995 | 0.925805065884455 | 0.855197382808074 | SAT1/AMD1 | 2 | FALSE | FALSE |
| robust_down | BP | GO:0007096 | regulation of exit from mitosis | 2/1829 | 12/10880 | 0.62389910731995 | 0.925805065884455 | 0.855197382808074 | ZW10/RGCC | 2 | FALSE | FALSE |
| robust_down | BP | GO:0007351 | tripartite regional subdivision | 2/1829 | 12/10880 | 0.62389910731995 | 0.925805065884455 | 0.855197382808074 | TBX3/PCSK6 | 2 | FALSE | FALSE |
| robust_down | BP | GO:0008595 | anterior/posterior axis specification, embryo | 2/1829 | 12/10880 | 0.62389910731995 | 0.925805065884455 | 0.855197382808074 | TBX3/PCSK6 | 2 | FALSE | FALSE |
| robust_down | BP | GO:0009159 | deoxyribonucleoside monophosphate catabolic process | 2/1829 | 12/10880 | 0.62389910731995 | 0.925805065884455 | 0.855197382808074 | DPYD/ADA | 2 | FALSE | FALSE |
| robust_down | BP | GO:0009437 | carnitine metabolic process | 2/1829 | 12/10880 | 0.62389910731995 | 0.925805065884455 | 0.855197382808074 | SHMT1/CPT1A | 2 | FALSE | FALSE |
| robust_down | BP | GO:0009954 | proximal/distal pattern formation | 2/1829 | 12/10880 | 0.62389910731995 | 0.925805065884455 | 0.855197382808074 | PBX1/OSR1 | 2 | FALSE | FALSE |
| robust_down | BP | GO:0016322 | neuron remodeling | 2/1829 | 12/10880 | 0.62389910731995 | 0.925805065884455 | 0.855197382808074 | C3/FARP2 | 2 | FALSE | FALSE |
| robust_down | BP | GO:0018022 | peptidyl-lysine methylation | 2/1829 | 12/10880 | 0.62389910731995 | 0.925805065884455 | 0.855197382808074 | EHMT1/SETD6 | 2 | FALSE | FALSE |
| robust_down | BP | GO:0031958 | nuclear receptor-mediated corticosteroid signaling pat | 2/1829 | 12/10880 | 0.62389910731995 | 0.925805065884455 | 0.855197382808074 | CREBRF/PER1 | 2 | FALSE | FALSE |
| robust_down | BP | GO:0032616 | interleukin-13 production | 2/1829 | 12/10880 | 0.62389910731995 | 0.925805065884455 | 0.855197382808074 | RARA/TNFRSF21 | 2 | FALSE | FALSE |
| robust_down | BP | GO:0032656 | regulation of interleukin-13 production | 2/1829 | 12/10880 | 0.62389910731995 | 0.925805065884455 | 0.855197382808074 | RARA/TNFRSF21 | 2 | FALSE | FALSE |
| robust_down | BP | GO:0032740 | positive regulation of interleukin-17 production | 2/1829 | 12/10880 | 0.62389910731995 | 0.925805065884455 | 0.855197382808074 | RFTN1/ZBTB7B | 2 | FALSE | FALSE |
| robust_down | BP | GO:0032753 | positive regulation of interleukin-4 production | 2/1829 | 12/10880 | 0.62389910731995 | 0.925805065884455 | 0.855197382808074 | RARA/CEBPB | 2 | FALSE | FALSE |
| robust_down | BP | GO:0033235 | positive regulation of protein sumoylation | 2/1829 | 12/10880 | 0.62389910731995 | 0.925805065884455 | 0.855197382808074 | UBA2/GNL3 | 2 | FALSE | FALSE |
| robust_down | BP | GO:0033275 | actin-myosin filament sliding | 2/1829 | 12/10880 | 0.62389910731995 | 0.925805065884455 | 0.855197382808074 | MYH6/MYL6 | 2 | FALSE | FALSE |
| robust_down | BP | GO:0033599 | regulation of mammary gland epithelial cell proliferation | 2/1829 | 12/10880 | 0.62389910731995 | 0.925805065884455 | 0.855197382808074 | RREB1/KDM5B | 2 | FALSE | FALSE |
| robust_down | BP | GO:0034454 | microtubule anchoring at centrosome | 2/1829 | 12/10880 | 0.62389910731995 | 0.925805065884455 | 0.855197382808074 | CCDC68/PCM1 | 2 | FALSE | FALSE |
| robust_down | BP | GO:0035930 | corticosteroid hormone secretion | 2/1829 | 12/10880 | 0.62389910731995 | 0.925805065884455 | 0.855197382808074 | AGTR1/SELENOM | 2 | FALSE | FALSE |
| robust_down | BP | GO:0042159 | lipoprotein catabolic process | 2/1829 | 12/10880 | 0.62389910731995 | 0.925805065884455 | 0.855197382808074 | APOB/LDLR | 2 | FALSE | FALSE |
| robust_down | BP | GO:0042762 | regulation of sulfur metabolic process | 2/1829 | 12/10880 | 0.62389910731995 | 0.925805065884455 | 0.855197382808074 | SP1/TPK1 | 2 | FALSE | FALSE |
| robust_down | BP | GO:0043392 | negative regulation of DNA binding | 2/1829 | 12/10880 | 0.62389910731995 | 0.925805065884455 | 0.855197382808074 | ZNF593/PSEN1 | 2 | FALSE | FALSE |
| robust_down | BP | GO:0043651 | linoleic acid metabolic process | 2/1829 | 12/10880 | 0.62389910731995 | 0.925805065884455 | 0.855197382808074 | ACSL1/FADS1 | 2 | FALSE | FALSE |
| robust_down | BP | GO:0044320 | cellular response to leptin stimulus | 2/1829 | 12/10880 | 0.62389910731995 | 0.925805065884455 | 0.855197382808074 | PID1/SIRT1 | 2 | FALSE | FALSE |
| robust_down | BP | GO:0045651 | positive regulation of macrophage differentiation | 2/1829 | 12/10880 | 0.62389910731995 | 0.925805065884455 | 0.855197382808074 | RIPK1/CSF1 | 2 | FALSE | FALSE |
| robust_down | BP | GO:0048665 | neuron fate specification | 2/1829 | 12/10880 | 0.62389910731995 | 0.925805065884455 | 0.855197382808074 | NFIA/SMAD4 | 2 | FALSE | FALSE |
| robust_down | BP | GO:0060713 | labyrinthine layer morphogenesis | 2/1829 | 12/10880 | 0.62389910731995 | 0.925805065884455 | 0.855197382808074 | NCOA1/SOCS3 | 2 | FALSE | FALSE |
| robust_down | BP | GO:0060837 | blood vessel endothelial cell differentiation | 2/1829 | 12/10880 | 0.62389910731995 | 0.925805065884455 | 0.855197382808074 | FOXJ2/RBPJ | 2 | FALSE | FALSE |
| robust_down | BP | GO:0061052 | negative regulation of cell growth involved in cardiac m | 2/1829 | 12/10880 | 0.62389910731995 | 0.925805065884455 | 0.855197382808074 | GSK3A/G6PD | 2 | FALSE | FALSE |
| robust_down | BP | GO:0061909 | autophagosome-lysosome fusion | 2/1829 | 12/10880 | 0.62389910731995 | 0.925805065884455 | 0.855197382808074 | TOM1/STX17 | 2 | FALSE | FALSE |
| robust_down | BP | GO:0071605 | monocyte chemotactic protein-1 production | 2/1829 | 12/10880 | 0.62389910731995 | 0.925805065884455 | 0.855197382808074 | APOD/SELENOK | 2 | FALSE | FALSE |
| robust_down | BP | GO:0071636 | positive regulation of transforming growth factor beta p | 2/1829 | 12/10880 | 0.62389910731995 | 0.925805065884455 | 0.855197382808074 | SMAD3/ATP6AP2 | 2 | FALSE | FALSE |
| robust_down | BP | GO:0071637 | regulation of monocyte chemotactic protein-1 productio | 2/1829 | 12/10880 | 0.62389910731995 | 0.925805065884455 | 0.855197382808074 | APOD/SELENOK | 2 | FALSE | FALSE |
| robust_down | BP | GO:0071731 | response to nitric oxide | 2/1829 | 12/10880 | 0.62389910731995 | 0.925805065884455 | 0.855197382808074 | FOXO1/CDK2 | 2 | FALSE | FALSE |
| robust_down | BP | GO:0090435 | protein localization to nuclear envelope | 2/1829 | 12/10880 | 0.62389910731995 | 0.925805065884455 | 0.855197382808074 | TMEM201/OSBPL8 | 2 | FALSE | FALSE |
| robust_down | BP | GO:0099151 | regulation of postsynaptic density assembly | 2/1829 | 12/10880 | 0.62389910731995 | 0.925805065884455 | 0.855197382808074 | PTPRS/CBLN1 | 2 | FALSE | FALSE |
| robust_down | BP | GO:0099505 | regulation of presynaptic membrane potential | 2/1829 | 12/10880 | 0.62389910731995 | 0.925805065884455 | 0.855197382808074 | KCNJ11/KCNJ8 | 2 | FALSE | FALSE |
| robust_down | BP | GO:0120180 | cell-substrate junction disassembly | 2/1829 | 12/10880 | 0.62389910731995 | 0.925805065884455 | 0.855197382808074 | STON1/RHOU | 2 | FALSE | FALSE |
| robust_down | BP | GO:0120181 | focal adhesion disassembly | 2/1829 | 12/10880 | 0.62389910731995 | 0.925805065884455 | 0.855197382808074 | STON1/RHOU | 2 | FALSE | FALSE |
| robust_down | BP | GO:0141212 | phospholipase C/protein kinase C signal transduction | 2/1829 | 12/10880 | 0.62389910731995 | 0.925805065884455 | 0.855197382808074 | ARHGAP6/PRKCD | 2 | FALSE | FALSE |
| robust_down | BP | GO:1900038 | negative regulation of cellular response to hypoxia | 2/1829 | 12/10880 | 0.62389910731995 | 0.925805065884455 | 0.855197382808074 | ENO1/PIK3CB | 2 | FALSE | FALSE |
| robust_down | BP | GO:1901503 | ether biosynthetic process | 2/1829 | 12/10880 | 0.62389910731995 | 0.925805065884455 | 0.855197382808074 | FASN/LPCAT2 | 2 | FALSE | FALSE |
| robust_down | BP | GO:1901722 | regulation of cell proliferation involved in kidney devel | 2/1829 | 12/10880 | 0.62389910731995 | 0.925805065884455 | 0.855197382808074 | EGR1/PDGFB | 2 | FALSE | FALSE |
| robust_down | BP | GO:1903377 | negative regulation of oxidative stress-induced neuron i | 2/1829 | 12/10880 | 0.62389910731995 | 0.925805065884455 | 0.855197382808074 | ATF4/NONO | 2 | FALSE | FALSE |
| robust_down | BP | GO:1903405 | protein localization to nuclear body | 2/1829 | 12/10880 | 0.62389910731995 | 0.925805065884455 | 0.855197382808074 | TCP1/CCT7 | 2 | FALSE | FALSE |
| robust_down | BP | GO:1903543 | positive regulation of exosomal secretion | 2/1829 | 12/10880 | 0.62389910731995 | 0.925805065884455 | 0.855197382808074 | HGS/SDCBP | 2 | FALSE | FALSE |
| robust_down | BP | GO:1903911 | positive regulation of receptor clustering | 2/1829 | 12/10880 | 0.62389910731995 | 0.925805065884455 | 0.855197382808074 | RAC1/ZDHHC2 | 2 | FALSE | FALSE |
| robust_down | BP | GO:1904152 | regulation of retrograde protein transport, ER to cytosol | 2/1829 | 12/10880 | 0.62389910731995 | 0.925805065884455 | 0.855197382808074 | EDEM2/BCAP31 | 2 | FALSE | FALSE |
| robust_down | BP | GO:1904181 | positive regulation of membrane depolarization | 2/1829 | 12/10880 | 0.62389910731995 | 0.925805065884455 | 0.855197382808074 | DCN/RACK1 | 2 | FALSE | FALSE |
| robust_down | BP | GO:1904867 | protein localization to Cajal body | 2/1829 | 12/10880 | 0.62389910731995 | 0.925805065884455 | 0.855197382808074 | TCP1/CCT7 | 2 | FALSE | FALSE |
| robust_down | BP | GO:1904872 | regulation of telomerase RNA localization to Cajal body | 2/1829 | 12/10880 | 0.62389910731995 | 0.925805065884455 | 0.855197382808074 | TCP1/CCT7 | 2 | FALSE | FALSE |
| robust_down | BP | GO:1905671 | regulation of lysosome organization | 2/1829 | 12/10880 | 0.62389910731995 | 0.925805065884455 | 0.855197382808074 | MCOLN1/YWHAZ | 2 | FALSE | FALSE |
| robust_down | BP | GO:2000345 | regulation of hepatocyte proliferation | 2/1829 | 12/10880 | 0.62389910731995 | 0.925805065884455 | 0.855197382808074 | LIMS2/XBP1 | 2 | FALSE | FALSE |
| robust_down | BP | GO:2001034 | positive regulation of double-strand break repair via n | 2/1829 | 12/10880 | 0.62389910731995 | 0.925805065884455 | 0.855197382808074 | RIF1/MAD2L2 | 2 | FALSE | FALSE |
| robust_down | BP | GO:0019693 | ribose phosphate metabolic process | 47/1829 | 289/10880 | 0.624376356399987 | 0.925805065884455 | 0.855197382808074 | PID1/NUPR1/DPYD/EP300/ADA/RFK/ENO1/MT-ND1/NU | 47 | FALSE | FALSE |
| robust_down | BP | GO:0055074 | calcium ion homeostasis | 33/1829 | 204/10880 | 0.625855446658495 | 0.925805065884455 | 0.855197382808074 | PTH1R/TMTC2/MCOLN1/ATF4/TPT1/ATP2A2/NGF/PKD2 | 33 | FALSE | FALSE |
| robust_down | BP | GO:0001662 | behavioral fear response | 4/1829 | 25/10880 | 0.625967424387001 | 0.925805065884455 | 0.855197382808074 | SLC1A1/MECP2/DPP4/LARGE1 | 4 | FALSE | FALSE |
| robust_down | BP | GO:0006298 | mismatch repair | 4/1829 | 25/10880 | 0.625967424387001 | 0.925805065884455 | 0.855197382808074 | WRN/MSH6/MCM8/MCM9 | 4 | FALSE | FALSE |
| robust_down | BP | GO:0006884 | cell volume homeostasis | 4/1829 | 25/10880 | 0.625967424387001 | 0.925805065884455 | 0.855197382808074 | NPM1/WNK3/LRRC8A/SLC12A7 | 4 | FALSE | FALSE |
| robust_down | BP | GO:0010464 | regulation of mesenchymal cell proliferation | 4/1829 | 25/10880 | 0.625967424387001 | 0.925805065884455 | 0.855197382808074 | IRS2/PHF14/CTNNBIP1/TGFBR2 | 4 | FALSE | FALSE |

| set | ONTOLOGY | ID | Description | GeneRatio | BgRatio | pvalue | p.adjust | qvalue | geneID | Count | contains_NPPA | contains_NPPB |
|---|---|---|---|---|---|---|---|---|---|---|---|---|
| robust_down | BP | GO:0031295 | T cell costimulation | 4/1829 | 25/10880 | 0.625967424387001 | 0.925805065884455 | 0.855197382808074 | MAP3K8/DPP4/YES1/PDPK1 | 4 | FALSE | FALSE |
| robust_down | BP | GO:0033119 | negative regulation of RNA splicing | 4/1829 | 25/10880 | 0.625967424387001 | 0.925805065884455 | 0.855197382808074 | PTBP1/NPM1/PTBP3/HNRNPK | 4 | FALSE | FALSE |
| robust_down | BP | GO:0035094 | response to nicotine | 4/1829 | 25/10880 | 0.625967424387001 | 0.925805065884455 | 0.855197382808074 | MMP2/RELA/VCAM1/MSX1 | 4 | FALSE | FALSE |
| robust_down | BP | GO:0035767 | endothelial cell chemotaxis | 4/1829 | 25/10880 | 0.625967424387001 | 0.925805065884455 | 0.855197382808074 | NR4A1/EGR3/PRKD1/MET | 4 | FALSE | FALSE |
| robust_down | BP | GO:0045494 | photoreceptor cell maintenance | 4/1829 | 25/10880 | 0.625967424387001 | 0.925805065884455 | 0.855197382808074 | DRAM2/CLN8/TUB/NPHP4 | 4 | FALSE | FALSE |
| robust_down | BP | GO:0090322 | regulation of superoxide metabolic process | 4/1829 | 25/10880 | 0.625967424387001 | 0.925805065884455 | 0.855197382808074 | FBLN5/PRKCD/PRKCE/CD36 | 4 | FALSE | FALSE |
| robust_down | BP | GO:0141087 | positive regulation of inflammasome-mediated signalin | 4/1829 | 25/10880 | 0.625967424387001 | 0.925805065884455 | 0.855197382808074 | TLR4/PRKD1/MAVS/CD36 | 4 | FALSE | FALSE |
| robust_down | BP | GO:1904358 | positive regulation of telomere maintenance via telomer | 4/1829 | 25/10880 | 0.625967424387001 | 0.925805065884455 | 0.855197382808074 | HNRNPA2B1/TCP1/CCT7/TNKS2 | 4 | FALSE | FALSE |
| robust_down | BP | GO:0006518 | peptide metabolic process | 7/1829 | 44/10880 | 0.626126655270197 | 0.925805065884455 | 0.855197382808074 | CTSH/GGT5/SLC1A1/FURIN/ECE1/TPP1/CPM | 7 | FALSE | FALSE |
| robust_down | BP | GO:0035384 | thioester biosynthetic process | 7/1829 | 44/10880 | 0.626126655270197 | 0.925805065884455 | 0.855197382808074 | ACACB/ACSL1/ACSS1/FASN/TPK1/MLYCD/ACACA | 7 | FALSE | FALSE |
| robust_down | BP | GO:0050918 | positive chemotaxis | 7/1829 | 44/10880 | 0.626126655270197 | 0.925805065884455 | 0.855197382808074 | SMAD3/CREB3/ALKBH1/PDGFB/CCL2/MET/GPNMB | 7 | FALSE | FALSE |
| robust_down | BP | GO:0071616 | acyl-CoA biosynthetic process | 7/1829 | 44/10880 | 0.626126655270197 | 0.925805065884455 | 0.855197382808074 | ACACB/ACSL1/ACSS1/FASN/TPK1/MLYCD/ACACA | 7 | FALSE | FALSE |
| robust_down | BP | GO:2001238 | positive regulation of extrinsic apoptotic signaling path | 7/1829 | 44/10880 | 0.626126655270197 | 0.925805065884455 | 0.855197382808074 | LTBR/RIPK1/BCL10/HYAL2/PDIA3/TLR4/ATF3 | 7 | FALSE | FALSE |
| robust_down | BP | GO:0032436 | positive regulation of proteasomal ubiquitin-dependent | 11/1829 | 69/10880 | 0.626661230839212 | 0.926329696647866 | 0.855682001949125 | RACK1/KEAP1/DVL1/ZER1/SIRT1/BBS7/PSEN1/GSK3A/S | 11 | FALSE | FALSE |
| robust_down | BP | GO:0070227 | lymphocyte apoptotic process | 10/1829 | 63/10880 | 0.631287465891583 | 0.932633116897742 | 0.86150468395755 | IRS2/RIPK1/ADA/NFKBIZ/BCL3/BCL10/TSC22D3/PKN1/T | 10 | FALSE | FALSE |
| robust_down | BP | GO:0098869 | cellular oxidant detoxification | 10/1829 | 63/10880 | 0.631287465891583 | 0.932633116897742 | 0.86150468395755 | FBLN5/UBIAD1/TPO/MGST1/TXNRD3/PRDX6/CAT/ALOX | 10 | FALSE | FALSE |
| robust_down | BP | GO:0010976 | positive regulation of neuron projection development | 20/1829 | 125/10880 | 0.633416550794394 | 0.934750476675971 | 0.863460560639942 | NEGR1/KDM1A/EP300/BAIAP2/SERPINF1/DVL1/RGMA/ | 20 | FALSE | FALSE |
| robust_down | BP | GO:0051282 | regulation of sequestering of calcium ion | 14/1829 | 88/10880 | 0.633981677439228 | 0.934750476675971 | 0.863460560639942 | MCOLN1/NGF/PKD2/ITPR2/PDPK1/JPH1/F2RL3/PRKCE/[illegible] | 14 | FALSE | FALSE |
| robust_down | BP | GO:0090263 | positive regulation of canonical Wnt signaling pathway | 14/1829 | 88/10880 | 0.633981677439228 | 0.934750476675971 | 0.863460560639942 | EGFR/JUP/LGR4/EDA/DAAM2/SMAD3/RNF220/TMEM1[illegible] | 14 | FALSE | FALSE |
| robust_down | BP | GO:1903900 | regulation of viral life cycle | 14/1829 | 88/10880 | 0.633981677439228 | 0.934750476675971 | 0.863460560639942 | AXL/ILF3/TMEM39A/IFITM2/FURIN/FMR1/DDX5/INPP5 | 14 | FALSE | FALSE |
| robust_down | BP | GO:0033173 | calcineurin-NFAT signaling cascade | 6/1829 | 38/10880 | 0.634087728422627 | 0.934750476675971 | 0.863460560639942 | PTBP1/PPP3CA/NFATC4/LMCD1/NFATC3/NFAT5 | 6 | FALSE | FALSE |
| robust_down | BP | GO:0035196 | miRNA processing | 6/1829 | 38/10880 | 0.634087728422627 | 0.934750476675971 | 0.863460560639942 | RIPK1/HNRNPA2B1/ZC3H7B/SMAD3/PRKRA/DDX5 | 6 | FALSE | FALSE |
| robust_down | BP | GO:0007034 | vacuolar transport | 26/1829 | 162/10880 | 0.635631475769953 | 0.934750476675971 | 0.863460560639942 | RBSN/PTPN23/IGF2R/SNX16/TGFBRAP1/HGS/NPC1/VPS | 26 | FALSE | FALSE |
| robust_down | BP | GO:0051248 | negative regulation of protein metabolic process | 76/1829 | 466/10880 | 0.636085723478412 | 0.934750476675971 | 0.863460560639942 | GAS1/TIMP3/GPRC5A/RELA/RACK1/SPRY2/EGFR/ILF3/ | 76 | FALSE | FALSE |
| robust_down | BP | GO:0051453 | regulation of intracellular pH | 9/1829 | 57/10880 | 0.636679959863527 | 0.934750476675971 | 0.863460560639942 | SLC9A7/ATP6V0A1/SLC4A7/HVCN1/SLC4A2/ATP6AP2/T | 9 | FALSE | FALSE |
| robust_down | BP | GO:1901137 | carbohydrate derivative biosynthetic process | 73/1829 | 448/10880 | 0.637309185949989 | 0.934750476675971 | 0.863460560639942 | MGAT1/PID1/ALG12/UST/TMTC2/MAN1A1/CHST7/PIG[illegible] | 73 | FALSE | FALSE |
| robust_down | BP | GO:0007498 | mesoderm development | 13/1829 | 82/10880 | 0.637669015747997 | 0.934750476675971 | 0.863460560639942 | KLF4/SNAI1/TBX3/ITGB4/EPHA2/SMAD3/OSR1/PALB2/ | 13 | FALSE | FALSE |
| robust_down | BP | GO:0042542 | response to hydrogen peroxide | 13/1829 | 82/10880 | 0.637669015747997 | 0.934750476675971 | 0.863460560639942 | KLF4/MMP2/RELA/RIPK1/AREG/DUSP1/PRKCD/SIRT1/M | 13 | FALSE | FALSE |
| robust_down | BP | GO:0090288 | negative regulation of cellular response to growth factor | 13/1829 | 82/10880 | 0.637669015747997 | 0.934750476675971 | 0.863460560639942 | DCN/SPRY2/SKI/MMRN2/MMRN1/HGS/CASK/LEMD3/P[illegible] | 13 | FALSE | FALSE |
| robust_down | BP | GO:0000725 | recombinational repair | 24/1829 | 150/10880 | 0.639274093600957 | 0.934750476675971 | 0.863460560639942 | KDM1A/WRN/CREBBP/RBBP8/EPC1/RIF1/RNF169/TRR | 24 | FALSE | FALSE |
| robust_down | BP | GO:0043244 | regulation of protein-containing complex disassembly | 17/1829 | 107/10880 | 0.641227474851991 | 0.934750476675971 | 0.863460560639942 | GSN/EPS8/TOM1/TBC1D25/EIF5AL1/TMOD3/TMEM39A | 17 | FALSE | FALSE |
| robust_down | BP | GO:0036465 | synaptic vesicle recycling | 12/1829 | 76/10880 | 0.641819619065176 | 0.934750476675971 | 0.863460560639942 | AP2A2/RAC1/SYT7/STON1/AP3S2/ITSN2/ACTB/SNX9/GI | 12 | FALSE | FALSE |
| robust_down | BP | GO:0061387 | regulation of extent of cell growth | 12/1829 | 76/10880 | 0.641819619065176 | 0.934750476675971 | 0.863460560639942 | PTPRS/SHTN1/RGMA/ULK1/IST1/NGF/OLFM1/ARHGAP4 | 12 | FALSE | FALSE |
| robust_down | BP | GO:0000028 | ribosomal small subunit assembly | 3/1829 | 19/10880 | 0.642118344271416 | 0.934750476675971 | 0.863460560639942 | RPS6/XRCC5/RPSA | 3 | FALSE | FALSE |
| robust_down | BP | GO:0001702 | gastrulation with mouth forming second | 3/1829 | 19/10880 | 0.642118344271416 | 0.934750476675971 | 0.863460560639942 | PLPP3/SMAD4/MEGF8 | 3 | FALSE | FALSE |
| robust_down | BP | GO:0001958 | endochondral ossification | 3/1829 | 19/10880 | 0.642118344271416 | 0.934750476675971 | 0.863460560639942 | MMP14/NPR2/ALPL | 3 | FALSE | FALSE |
| robust_down | BP | GO:0006968 | cellular defense response | 3/1829 | 19/10880 | 0.642118344271416 | 0.934750476675971 | 0.863460560639942 | RELA/BCL10/VEZF1 | 3 | FALSE | FALSE |
| robust_down | BP | GO:0008156 | negative regulation of DNA replication | 3/1829 | 19/10880 | 0.642118344271416 | 0.934750476675971 | 0.863460560639942 | TP53BP1/BCL6/S100A11 | 3 | FALSE | FALSE |
| robust_down | BP | GO:0009220 | pyrimidine ribonucleotide biosynthetic process | 3/1829 | 19/10880 | 0.642118344271416 | 0.934750476675971 | 0.863460560639942 | CMPK1/UCK1/AK9 | 3 | FALSE | FALSE |
| robust_down | BP | GO:0018198 | peptidyl-cysteine modification | 3/1829 | 19/10880 | 0.642118344271416 | 0.934750476675971 | 0.863460560639942 | ZDHHC20/ZDHHC2/ZDHHC9 | 3 | FALSE | FALSE |
| robust_down | BP | GO:0019934 | cGMP-mediated signaling | 3/1829 | 19/10880 | 0.642118344271416 | 0.934750476675971 | 0.863460560639942 | ADNP/GUCY1A2/CD36 | 3 | FALSE | FALSE |
| robust_down | BP | GO:0032228 | regulation of synaptic transmission, GABAergic | 3/1829 | 19/10880 | 0.642118344271416 | 0.934750476675971 | 0.863460560639942 | NLGN2/PRKCE/PLCL2 | 3 | FALSE | FALSE |
| robust_down | BP | GO:0032986 | protein-DNA complex disassembly | 3/1829 | 19/10880 | 0.642118344271416 | 0.934750476675971 | 0.863460560639942 | GRWD1/SMARCD2/SSRP1 | 3 | FALSE | FALSE |
| robust_down | BP | GO:0036075 | replacement ossification | 3/1829 | 19/10880 | 0.642118344271416 | 0.934750476675971 | 0.863460560639942 | MMP14/NPR2/ALPL | 3 | FALSE | FALSE |
| robust_down | BP | GO:0038203 | TORC2 signaling | 3/1829 | 19/10880 | 0.642118344271416 | 0.934750476675971 | 0.863460560639942 | EP300/DEPTOR/NCKAP1L | 3 | FALSE | FALSE |
| robust_down | BP | GO:0043153 | entrainment of circadian clock by photoperiod | 3/1829 | 19/10880 | 0.642118344271416 | 0.934750476675971 | 0.863460560639942 | USP2/PPP1CC/PER1 | 3 | FALSE | FALSE |
| robust_down | BP | GO:0045066 | regulatory T cell differentiation | 3/1829 | 19/10880 | 0.642118344271416 | 0.934750476675971 | 0.863460560639942 | VSIR/FOXO3/BCL6 | 3 | FALSE | FALSE |
| robust_down | BP | GO:0046782 | regulation of viral transcription | 3/1829 | 19/10880 | 0.642118344271416 | 0.934750476675971 | 0.863460560639942 | ZFP36/DHX9/HEXIM1 | 3 | FALSE | FALSE |
| robust_down | BP | GO:0046931 | pore complex assembly | 3/1829 | 19/10880 | 0.642118344271416 | 0.934750476675971 | 0.863460560639942 | AHCTF1/NUP205/NUP153 | 3 | FALSE | FALSE |
| robust_down | BP | GO:0048730 | epidermis morphogenesis | 3/1829 | 19/10880 | 0.642118344271416 | 0.934750476675971 | 0.863460560639942 | KLF4/SNAI1/NAGLU | 3 | FALSE | FALSE |
| robust_down | BP | GO:0050869 | negative regulation of B cell activation | 3/1829 | 19/10880 | 0.642118344271416 | 0.934750476675971 | 0.863460560639942 | PKN1/TNFRSF21/BCL6 | 3 | FALSE | FALSE |
| robust_down | BP | GO:0051281 | positive regulation of release of sequestered calcium ion | 3/1829 | 19/10880 | 0.642118344271416 | 0.934750476675971 | 0.863460560639942 | PDPK1/F2RL3/HTT | 3 | FALSE | FALSE |
| robust_down | BP | GO:0060045 | positive regulation of cardiac muscle cell proliferation | 3/1829 | 19/10880 | 0.642118344271416 | 0.934750476675971 | 0.863460560639942 | TGFBR3/PIM1/RBPJ | 3 | FALSE | FALSE |
| robust_down | BP | GO:0061621 | canonical glycolysis | 3/1829 | 19/10880 | 0.642118344271416 | 0.934750476675971 | 0.863460560639942 | ENO1/FOXK2/FOXK1 | 3 | FALSE | FALSE |
| robust_down | BP | GO:0061718 | glucose catabolic process to pyruvate | 3/1829 | 19/10880 | 0.642118344271416 | 0.934750476675971 | 0.863460560639942 | ENO1/FOXK2/FOXK1 | 3 | FALSE | FALSE |
| robust_down | BP | GO:0061952 | midbody abscission | 3/1829 | 19/10880 | 0.642118344271416 | 0.934750476675971 | 0.863460560639942 | IST1/CHMP3/MTMR3 | 3 | FALSE | FALSE |
| robust_down | BP | GO:0071624 | positive regulation of granulocyte chemotaxis | 3/1829 | 19/10880 | 0.642118344271416 | 0.934750476675971 | 0.863460560639942 | RAC1/C3AR1/NCKAP1L | 3 | FALSE | FALSE |
| robust_down | BP | GO:0072576 | liver morphogenesis | 3/1829 | 19/10880 | 0.642118344271416 | 0.934750476675971 | 0.863460560639942 | LIMS2/CEBPB/XBP1 | 3 | FALSE | FALSE |
| robust_down | BP | GO:0072663 | establishment of protein localization to peroxisome | 3/1829 | 19/10880 | 0.642118344271416 | 0.934750476675971 | 0.863460560639942 | LONP2/RAB8B/HACL1 | 3 | FALSE | FALSE |
| robust_down | BP | GO:0097107 | postsynaptic density assembly | 3/1829 | 19/10880 | 0.642118344271416 | 0.934750476675971 | 0.863460560639942 | NLGN2/PTPRS/CBLN1 | 3 | FALSE | FALSE |
| robust_down | BP | GO:0099560 | synaptic membrane adhesion | 3/1829 | 19/10880 | 0.642118344271416 | 0.934750476675971 | 0.863460560639942 | PTPRS/SPARCL1/ITGA3 | 3 | FALSE | FALSE |
| robust_down | BP | GO:0141198 | protein branched polyubiquitination | 3/1829 | 19/10880 | 0.642118344271416 | 0.934750476675971 | 0.863460560639942 | ANAPC5/ANAPC1/ITCH | 3 | FALSE | FALSE |

| set | ONTOLOGY | ID | Description | GeneRatio | BgRatio | pvalue | p.adjust | qvalue | geneID | Count | contains_NPPA | contains_NPPB |
|---|---|---|---|---|---|---|---|---|---|---|---|---|
| robust_down | BP | GO:1905145 | cellular response to acetylcholine | 3/1829 | 19/10880 | 0.642118344271416 | 0.934750476675971 | 0.863460560639942 | GNAQ/GNA11/LARGE1 | 3 | FALSE | FALSE |
| robust_down | BP | GO:1905820 | positive regulation of chromosome separation | 3/1829 | 19/10880 | 0.642118344271416 | 0.934750476675971 | 0.863460560639942 | ANAPC5/NSMCE2/NCAPD3 | 3 | FALSE | FALSE |
| robust_down | BP | GO:0006623 | protein targeting to vacuole | 8/1829 | 51/10880 | 0.643058653843417 | 0.934750476675971 | 0.863460560639942 | SNX16/HGS/VPS37C/PIK3R4/KCMF1/VPS53/VPS13A/VPS | 8 | FALSE | FALSE |
| robust_down | BP | GO:0031016 | pancreas development | 8/1829 | 51/10880 | 0.643058653843417 | 0.934750476675971 | 0.863460560639942 | HES1/RHEB/PDPK1/GSK3A/XBP1/SRP54/MET/NR5A2 | 8 | FALSE | FALSE |
| robust_down | BP | GO:0043266 | regulation of potassium ion transport | 8/1829 | 51/10880 | 0.643058653843417 | 0.934750476675971 | 0.863460560639942 | ATF4/KCNIP2/GNB2/KCNAB2/CD63/YWHAE/FLNA/KCNI[illegible] | 8 | FALSE | FALSE |
| robust_down | BP | GO:0015844 | monoamine transport | 5/1829 | 32/10880 | 0.644309693268314 | 0.934750476675971 | 0.863460560639942 | MECP2/SLC22A3/ACTB/ADRA2B/KCNB1 | 5 | FALSE | FALSE |
| robust_down | BP | GO:0019226 | transmission of nerve impulse | 5/1829 | 32/10880 | 0.644309693268314 | 0.934750476675971 | 0.863460560639942 | NPR2/PLEC/GPRIN3/FMR1/KCNJ8 | 5 | FALSE | FALSE |
| robust_down | BP | GO:0030501 | positive regulation of bone mineralization | 5/1829 | 32/10880 | 0.644309693268314 | 0.934750476675971 | 0.863460560639942 | RXRA/BMP2/SMAD3/OSR1/FAM20C | 5 | FALSE | FALSE |
| robust_down | BP | GO:0045023 | G0 to G1 transition | 5/1829 | 32/10880 | 0.644309693268314 | 0.934750476675971 | 0.863460560639942 | FOXO4/CCNC/ACTB/SMARCD2/ARID1B | 5 | FALSE | FALSE |
| robust_down | BP | GO:0046329 | negative regulation of JNK cascade | 5/1829 | 32/10880 | 0.644309693268314 | 0.934750476675971 | 0.863460560639942 | ITCH/AIDA/PER1/HIPK3/DNAJA1 | 5 | FALSE | FALSE |
| robust_down | BP | GO:0048512 | circadian behavior | 5/1829 | 32/10880 | 0.644309693268314 | 0.934750476675971 | 0.863460560639942 | ADA/EGR1/USP2/NR1D1/NAGLU | 5 | FALSE | FALSE |
| robust_down | BP | GO:0062125 | regulation of mitochondrial gene expression | 5/1829 | 32/10880 | 0.644309693268314 | 0.934750476675971 | 0.863460560639942 | KANSL1/ALKBH1/METTL4/MTERF3/LRPPRC | 5 | FALSE | FALSE |
| robust_down | BP | GO:0097242 | amyloid-beta clearance | 5/1829 | 32/10880 | 0.644309693268314 | 0.934750476675971 | 0.863460560639942 | C3/MARCO/LDLR/RAB11A/CD36 | 5 | FALSE | FALSE |
| robust_down | BP | GO:1902235 | regulation of endoplasmic reticulum stress-induced intri | 5/1829 | 32/10880 | 0.644309693268314 | 0.934750476675971 | 0.863460560639942 | SIRT1/NCK1/NCK2/CREB3/XBP1 | 5 | FALSE | FALSE |
| robust_down | BP | GO:1902305 | regulation of sodium ion transmembrane transport | 5/1829 | 32/10880 | 0.644309693268314 | 0.934750476675971 | 0.863460560639942 | WNK3/OSR1/PRKCE/UTRN/ACTN4 | 5 | FALSE | FALSE |
| robust_down | BP | GO:1903749 | positive regulation of establishment of protein localizat | 5/1829 | 32/10880 | 0.644309693268314 | 0.934750476675971 | 0.863460560639942 | RHOU/GSK3A/ARIH2/RNF31/UBE2L3 | 5 | FALSE | FALSE |
| robust_down | BP | GO:0000422 | autophagy of mitochondrion | 16/1829 | 101/10880 | 0.64433023348594 | 0.934750476675971 | 0.863460560639942 | SREBF1/SNX30/FUNDC2/ULK1/SLC25A4/MARK2/ARFIP2 | 16 | FALSE | FALSE |
| robust_down | BP | GO:0021782 | glial cell development | 16/1829 | 101/10880 | 0.64433023348594 | 0.934750476675971 | 0.863460560639942 | SKI/LPAR1/TPPP/EIF2B5/ITGB4/RAF1/LDLR/PLEC/PARD | 16 | FALSE | FALSE |
| robust_down | BP | GO:0060294 | cilium movement involved in cell motility | 11/1829 | 70/10880 | 0.646530848228306 | 0.937678992659853 | 0.866165729683854 | TTLL5/PLTP/APOB/CCNYL1/CFAP77/POC1B/ASH1L/VPS1 | 11 | FALSE | FALSE |
| robust_down | BP | GO:0009165 | nucleotide biosynthetic process | 27/1829 | 169/10880 | 0.646847414453277 | 0.937874149318441 | 0.866346002475408 | PID1/ADA/RFK/ENO1/MT-ND1/SLC4A7/ATIC/SLC25A1 | 27 | FALSE | FALSE |
| robust_down | BP | GO:0030003 | intracellular monoatomic cation homeostasis | 55/1829 | 340/10880 | 0.647379232666377 | 0.938258203184074 | 0.866700765991887 | SCARA5/PTH1R/SLC9A7/ATP6V0A1/MCOLN1/ATF4/ANK | 55 | FALSE | FALSE |
| robust_down | BP | GO:0006575 | modified amino acid metabolic process | 20/1829 | 126/10880 | 0.648257921098473 | 0.938258203184074 | 0.866700765991887 | CHDH/TPO/ATIC/GGT5/SLC1A1/GSTM4/SHMT1/GGH/PA | 20 | FALSE | FALSE |
| robust_down | BP | GO:0042770 | signal transduction in response to DNA damage | 26/1829 | 163/10880 | 0.648705145956109 | 0.938258203184074 | 0.866700765991887 | ZNF385A/KDM1A/RAD1/FOXO4/SNAI1/NPM1/BCL3/FOX | 26 | FALSE | FALSE |
| robust_down | BP | GO:0043484 | regulation of RNA splicing | 26/1829 | 163/10880 | 0.648705145956109 | 0.938258203184074 | 0.866700765991887 | PTBP1/PUF60/RBM19/NPM1/PTBP3/AHNAK/TRRAP/HN | 26 | FALSE | FALSE |
| robust_down | BP | GO:0000302 | response to reactive oxygen species | 25/1829 | 157/10880 | 0.650680670843683 | 0.938258203184074 | 0.866700765991887 | KLF4/MMP2/RELA/RACK1/FBLN5/RIPK1/PDGFRA/AREG/ | 25 | FALSE | FALSE |
| robust_down | BP | GO:0001707 | mesoderm formation | 7/1829 | 45/10880 | 0.65074234319354 | 0.938258203184074 | 0.866700765991887 | KLF4/SNAI1/ITGB4/EPHA2/SMAD3/AHDC1/ITGA3 | 7 | FALSE | FALSE |
| robust_down | BP | GO:0007062 | sister chromatid cohesion | 7/1829 | 45/10880 | 0.65074234319354 | 0.938258203184074 | 0.866700765991887 | STAG1/STAG2/MCMBP/PPP2R5D/SMC3/NSMCE2/CTCF | 7 | FALSE | FALSE |
| robust_down | BP | GO:1902459 | positive regulation of stem cell population maintenance | 7/1829 | 45/10880 | 0.65074234319354 | 0.938258203184074 | 0.866700765991887 | ING1/NCOA3/SAP30/DSG2/ACTB/BRMS1/BICRAL | 7 | FALSE | FALSE |
| robust_down | BP | GO:0034764 | positive regulation of transmembrane transport | 19/1829 | 120/10880 | 0.650958662164153 | 0.938258203184074 | 0.866700765991887 | IRS1/IRS2/C3/ACSL1/KCNIP2/WNK3/PPP3CA/KLF15/TC | 19 | FALSE | FALSE |
| robust_down | BP | GO:0044839 | cell cycle G2/M phase transition | 19/1829 | 120/10880 | 0.650958662164153 | 0.938258203184074 | 0.866700765991887 | RBBP8/FOXO4/STK35/PBX1/NPM1/FOXN3/AKAP8/PPM1 | 19 | FALSE | FALSE |
| robust_down | BP | GO:0010569 | regulation of double-strand break repair via homologou | 10/1829 | 64/10880 | 0.651931005923386 | 0.938258203184074 | 0.866700765991887 | KDM1A/CREBBP/EPC1/RIF1/TRRAP/ACTB/MAD2L2/MDC | 10 | FALSE | FALSE |
| robust_down | BP | GO:0032465 | regulation of cytokinesis | 10/1829 | 64/10880 | 0.651931005923386 | 0.938258203184074 | 0.866700765991887 | PKP4/AHCTF1/PIK3R4/RAB11A/CSPP1/PRKCE/CHMP3/G | 10 | FALSE | FALSE |
| robust_down | BP | GO:0060411 | cardiac septum morphogenesis | 10/1829 | 64/10880 | 0.651931005923386 | 0.938258203184074 | 0.866700765991887 | HES1/TGFBR3/RARA/TBX3/TGFBR2/ENG/SMAD4/TGFBR | 10 | FALSE | FALSE |
| robust_down | BP | GO:1901136 | carbohydrate derivative catabolic process | 31/1829 | 194/10880 | 0.652365549696346 | 0.938258203184074 | 0.866700765991887 | MGAT1/NUPR1/MAN1A1/DPYD/EP300/ADA/LYVE1/CST | 31 | FALSE | FALSE |
| robust_down | BP | GO:0050777 | negative regulation of immune response | 24/1829 | 151/10880 | 0.652785569410637 | 0.938258203184074 | 0.866700765991887 | SERPING1/STAT6/MCOLN1/ANXA1/CD55/ZC3H12A/FUR | 24 | FALSE | FALSE |
| robust_down | BP | GO:0051924 | regulation of calcium ion transport | 24/1829 | 151/10880 | 0.652785569410637 | 0.938258203184074 | 0.866700765991887 | HES1/PDGFRB/WNK3/PPP3CA/CASK/NGF/PKD2/TMX1/F | 24 | FALSE | FALSE |
| robust_down | BP | GO:0051607 | defense response to virus | 38/1829 | 237/10880 | 0.653748136283443 | 0.938258203184074 | 0.866700765991887 | RELA/GPR146/MORC3/ILF3/UAP1/ZC3H12A/IFITM2/BN | 38 | FALSE | FALSE |
| robust_down | BP | GO:0000423 | mitophagy | 13/1829 | 83/10880 | 0.655743472814796 | 0.938258203184074 | 0.866700765991887 | SREBF1/SNX30/ULK1/SLC25A4/ARFIP2/BNIP3L/GSK3A/ | 13 | FALSE | FALSE |
| robust_down | BP | GO:0006029 | proteoglycan metabolic process | 13/1829 | 83/10880 | 0.655743472814796 | 0.938258203184074 | 0.866700765991887 | UST/CHST7/HS6ST1/B3GNT7/BMP2/HS3ST3B1/DSEL/NA | 13 | FALSE | FALSE |
| robust_down | BP | GO:0010389 | regulation of G2/M transition of mitotic cell cycle | 13/1829 | 83/10880 | 0.655743472814796 | 0.938258203184074 | 0.866700765991887 | RBBP8/FOXO4/STK35/PBX1/FOXN3/CDK2/RINT1/MBTPS | 13 | FALSE | FALSE |
| robust_down | BP | GO:0045445 | myoblast differentiation | 13/1829 | 83/10880 | 0.655743472814796 | 0.938258203184074 | 0.866700765991887 | MAML1/EPAS1/TBX3/FLOT2/LRRC8A/PLEC/ACTB/MAP3[illegible] | 13 | FALSE | FALSE |
| robust_down | BP | GO:0051250 | negative regulation of lymphocyte activation | 17/1829 | 108/10880 | 0.657077894344714 | 0.938258203184074 | 0.866700765991887 | AXL/LRRC32/ANXA1/VSIR/PKN1/ZC3H12A/DLG5/SLC4A2 | 17 | FALSE | FALSE |
| robust_down | BP | GO:0002448 | mast cell mediated immunity | 4/1829 | 26/10880 | 0.658031626019299 | 0.938258203184074 | 0.866700765991887 | GATA2/PDPK1/SERPINB9/VAMP8 | 4 | FALSE | FALSE |
| robust_down | BP | GO:0007431 | salivary gland development | 4/1829 | 26/10880 | 0.658031626019299 | 0.938258203184074 | 0.866700765991887 | EGFR/LAMA5/EDA/XBP1 | 4 | FALSE | FALSE |
| robust_down | BP | GO:0009264 | deoxyribonucleotide catabolic process | 4/1829 | 26/10880 | 0.658031626019299 | 0.938258203184074 | 0.866700765991887 | DPYD/ADA/SAMHD1/MBD4 | 4 | FALSE | FALSE |
| robust_down | BP | GO:0021801 | cerebral cortex radial glia-guided migration | 4/1829 | 26/10880 | 0.658031626019299 | 0.938258203184074 | 0.866700765991887 | ZMIZ1/SUN2/LAMB1/ADGRG1 | 4 | FALSE | FALSE |
| robust_down | BP | GO:0022030 | telencephalon glial cell migration | 4/1829 | 26/10880 | 0.658031626019299 | 0.938258203184074 | 0.866700765991887 | ZMIZ1/SUN2/LAMB1/ADGRG1 | 4 | FALSE | FALSE |
| robust_down | BP | GO:0032965 | regulation of collagen biosynthetic process | 4/1829 | 26/10880 | 0.658031626019299 | 0.938258203184074 | 0.866700765991887 | KLF15/ERRFI1/GOT1/RGCC | 4 | FALSE | FALSE |
| robust_down | BP | GO:0035020 | regulation of Rac protein signal transduction | 4/1829 | 26/10880 | 0.658031626019299 | 0.938258203184074 | 0.866700765991887 | TEK/ARHGAP44/PIK3CB/ARHGAP17 | 4 | FALSE | FALSE |
| robust_down | BP | GO:0045292 | mRNA cis splicing, via spliceosome | 4/1829 | 26/10880 | 0.658031626019299 | 0.938258203184074 | 0.866700765991887 | SNRNP200/SART1/RBM17/DDX23 | 4 | FALSE | FALSE |
| robust_down | BP | GO:0045724 | positive regulation of cilium assembly | 4/1829 | 26/10880 | 0.658031626019299 | 0.938258203184074 | 0.866700765991887 | LPAR1/RAB11A/HTT/CEP120 | 4 | FALSE | FALSE |
| robust_down | BP | GO:0046386 | deoxyribose phosphate catabolic process | 4/1829 | 26/10880 | 0.658031626019299 | 0.938258203184074 | 0.866700765991887 | DPYD/ADA/SAMHD1/MBD4 | 4 | FALSE | FALSE |
| robust_down | BP | GO:0050858 | negative regulation of antigen receptor-mediated signal | 4/1829 | 26/10880 | 0.658031626019299 | 0.938258203184074 | 0.866700765991887 | EZR/CBLB/NCK1/PLCL2 | 4 | FALSE | FALSE |
| robust_down | BP | GO:0060043 | regulation of cardiac muscle cell proliferation | 4/1829 | 26/10880 | 0.658031626019299 | 0.938258203184074 | 0.866700765991887 | TGFBR3/TGFBR1/PIM1/RBPJ | 4 | FALSE | FALSE |
| robust_down | BP | GO:0060421 | positive regulation of heart growth | 4/1829 | 26/10880 | 0.658031626019299 | 0.938258203184074 | 0.866700765991887 | ACACB/TGFBR3/PIM1/RBPJ | 4 | FALSE | FALSE |
| robust_down | BP | GO:0060966 | regulation of gene silencing by regulatory ncRNA | 4/1829 | 26/10880 | 0.658031626019299 | 0.938258203184074 | 0.866700765991887 | RIPK1/ZFP36/FMR1/PRKRA | 4 | FALSE | FALSE |
| robust_down | BP | GO:0070536 | protein K63-linked deubiquitination | 4/1829 | 26/10880 | 0.658031626019299 | 0.938258203184074 | 0.866700765991887 | SPATA2/USP25/OTUD4/OTUD1 | 4 | FALSE | FALSE |
| robust_down | BP | GO:1904738 | vascular associated smooth muscle cell migration | 4/1829 | 26/10880 | 0.658031626019299 | 0.938258203184074 | 0.866700765991887 | GNA12/ADAMTS1/XBP1/PDGFB | 4 | FALSE | FALSE |
| robust_down | BP | GO:2000780 | negative regulation of double-strand break repair | 4/1829 | 26/10880 | 0.658031626019299 | 0.938258203184074 | 0.866700765991887 | RIF1/RNF169/MAD2L2/TP53BP1 | 4 | FALSE | FALSE |
| robust_down | BP | GO:0030032 | lamellipodium assembly | 9/1829 | 58/10880 | 0.65819319449417 | 0.938258203184074 | 0.866700765991887 | WASF2/CYFIP1/RAC1/EPHA2/ARFIP2/RHOD/NCK1/NCK2 | 9 | FALSE | FALSE |
| robust_down | BP | GO:0032409 | regulation of transporter activity | 9/1829 | 58/10880 | 0.65819319449417 | 0.938258203184074 | 0.866700765991887 | WNK3/AHNAK/PRKCD/TCAF1/FMR1/SGK1/PIM1/HTT/A | 9 | FALSE | FALSE |
| robust_down | BP | GO:0016242 | negative regulation of macroautophagy | 6/1829 | 39/10880 | 0.660214035988919 | 0.938258203184074 | 0.866700765991887 | NUPR1/SEC22B/NPC1/TMEM39A/PHF23/PPTC7 | 6 | FALSE | FALSE |

| set | ONTOLOGY | ID | Description | GeneRatio | BgRatio | pvalue | p.adjust | qvalue | geneID | Count | contains_NPPA | contains_NPPB |
|---|---|---|---|---|---|---|---|---|---|---|---|---|
| robust_down | BP | GO:0032732 | positive regulation of interleukin-1 production | 6/1829 | 39/10880 | 0.660214035988919 | 0.938258203184074 | 0.866700765991887 | RELA/MALT1/EGR1/SMAD3/TLR4/CD36 | 6 | FALSE | FALSE |
| robust_down | BP | GO:0034205 | amyloid-beta formation | 6/1829 | 39/10880 | 0.660214035988919 | 0.938258203184074 | 0.866700765991887 | RELA/SP1/PSEN1/GSK3A/SPON1/ABCG1 | 6 | FALSE | FALSE |
| robust_down | BP | GO:0035088 | establishment or maintenance of apical/basal cell polari | 6/1829 | 39/10880 | 0.660214035988919 | 0.938258203184074 | 0.866700765991887 | MARK2/DLG3/PARD3/DLG5/EZR/RHOA | 6 | FALSE | FALSE |
| robust_down | BP | GO:0035330 | regulation of hippo signaling | 6/1829 | 39/10880 | 0.660214035988919 | 0.938258203184074 | 0.866700765991887 | SIRT1/DLG5/MARK3/YWHAE/STRN4/WWC3 | 6 | FALSE | FALSE |
| robust_down | BP | GO:0061245 | establishment or maintenance of bipolar cell polarity | 6/1829 | 39/10880 | 0.660214035988919 | 0.938258203184074 | 0.866700765991887 | MARK2/DLG3/PARD3/DLG5/EZR/RHOA | 6 | FALSE | FALSE |
| robust_down | BP | GO:0071168 | protein localization to chromatin | 6/1829 | 39/10880 | 0.660214035988919 | 0.938258203184074 | 0.866700765991887 | BRD2/EP300/MCM8/MCM9/INTS6/INTS8 | 6 | FALSE | FALSE |
| robust_down | BP | GO:0021549 | cerebellum development | 12/1829 | 77/10880 | 0.660469648822868 | 0.938258203184074 | 0.866700765991887 | PTPRS/LPAR1/ATIC/NCOA1/MECP2/NCOR2/PSEN1/NAG | 12 | FALSE | FALSE |
| robust_down | BP | GO:1901890 | positive regulation of cell junction assembly | 12/1829 | 77/10880 | 0.660469648822868 | 0.938258203184074 | 0.866700765991887 | CLSTN2/NLGN2/TEK/RAC1/ACVRL1/EPHA2/SMAD3/TPB | 12 | FALSE | FALSE |
| robust_down | BP | GO:0042274 | ribosomal small subunit biogenesis | 16/1829 | 102/10880 | 0.66056502419193 | 0.938258203184074 | 0.866700765991887 | RPS5/DHX37/NPM1/TBL3/UTP18/RPS6/RPS12/XRCC5/R | 16 | FALSE | FALSE |
| robust_down | BP | GO:0051225 | spindle assembly | 16/1829 | 102/10880 | 0.66056502419193 | 0.938258203184074 | 0.866700765991887 | GPSM2/STAG1/STAG2/CCDC69/SMC3/RAB11A/HNRNPU | 16 | FALSE | FALSE |
| robust_down | BP | GO:0006790 | sulfur compound metabolic process | 32/1829 | 201/10880 | 0.662426016752171 | 0.938258203184074 | 0.866700765991887 | ACSM3/CHST7/SP1/SLC5A6/COASY/HSD17B4/ACACB/M | 32 | FALSE | FALSE |
| robust_down | BP | GO:0001838 | embryonic epithelial tube formation | 15/1829 | 96/10880 | 0.664394988831964 | 0.938258203184074 | 0.866700765991887 | BRD2/PTCH1/SKI/CECR2/RGMA/RARA/BCL10/IFT122/O | 15 | FALSE | FALSE |
| robust_down | BP | GO:0035329 | hippo signaling | 8/1829 | 52/10880 | 0.665557586991284 | 0.938258203184074 | 0.866700765991887 | SIRT1/DLG5/MARK3/TEAD2/YWHAE/TEAD1/STRN4/WW | 8 | FALSE | FALSE |
| robust_down | BP | GO:1901799 | negative regulation of proteasomal protein catabolic pro | 8/1829 | 52/10880 | 0.665557586991284 | 0.938258203184074 | 0.866700765991887 | UBXN1/BAG6/USP25/UBXN2A/SENP1/TLK2/F8A1/SGTA | 8 | FALSE | FALSE |
| robust_down | BP | GO:1902476 | chloride transmembrane transport | 8/1829 | 52/10880 | 0.665557586991284 | 0.938258203184074 | 0.866700765991887 | CLCN7/SLC1A1/LRRC8A/SLC4A2/SLC12A7/CLCC1/BEST1/ | 8 | FALSE | FALSE |
| robust_down | BP | GO:0007041 | lysosomal transport | 19/1829 | 121/10880 | 0.665790048736538 | 0.938258203184074 | 0.866700765991887 | RBSN/IGF2R/SNX16/TGFBRAP1/HGS/NPC1/PIK3R4/UEV | 19 | FALSE | FALSE |
| robust_down | BP | GO:0005977 | glycogen metabolic process | 11/1829 | 71/10880 | 0.665813506213799 | 0.938258203184074 | 0.866700765991887 | IRS1/IRS2/PPP1CC/PYGL/NR1D1/GSK3A/PPP1R3F/EPM2 | 11 | FALSE | FALSE |
| robust_down | BP | GO:0019319 | hexose biosynthetic process | 11/1829 | 71/10880 | 0.665813506213799 | 0.938258203184074 | 0.866700765991887 | EP300/ATF4/ENO1/CRTC2/FOXO1/SLC25A13/SIRT1/PCK | 11 | FALSE | FALSE |
| robust_down | BP | GO:0010639 | negative regulation of organelle organization | 45/1829 | 281/10880 | 0.665910442658303 | 0.938258203184074 | 0.866700765991887 | GSN/WASF2/NUPR1/EPS8/CORO2B/ZW10/LPAR1/RAD1/ | 45 | FALSE | FALSE |
| robust_down | BP | GO:0006874 | intracellular calcium ion homeostasis | 30/1829 | 189/10880 | 0.665925705103929 | 0.938258203184074 | 0.866700765991887 | PTH1R/MCOLN1/ATF4/TPT1/ATP2A2/NGF/PKD2/PSEN1/ | 30 | FALSE | FALSE |
| robust_down | BP | GO:0034765 | regulation of monoatomic ion transmembrane transport | 30/1829 | 189/10880 | 0.665925705103929 | 0.938258203184074 | 0.866700765991887 | KCNIP2/WNK3/PPP3CA/KCNJ11/AHNAK/KCNJ12/GNB2/[illegible] | 30 | FALSE | FALSE |
| robust_down | BP | GO:0098662 | inorganic cation transmembrane transport | 77/1829 | 476/10880 | 0.66666247642283 | 0.938258203184074 | 0.866700765991887 | SCARA5/CLCN7/SLC9A7/ATP6V0A1/MCOLN1/SLC5A6/SL | 77 | FALSE | FALSE |
| robust_down | BP | GO:0000724 | double-strand break repair via homologous recombinati | 23/1829 | 146/10880 | 0.668512996182602 | 0.938258203184074 | 0.866700765991887 | KDM1A/WRN/CREBBP/RBBP8/EPC1/RIF1/RNF169/TRR | 23 | FALSE | FALSE |
| robust_down | BP | GO:2000060 | positive regulation of ubiquitin-dependent protein catab | 14/1829 | 90/10880 | 0.668623331672481 | 0.938258203184074 | 0.866700765991887 | RACK1/KEAP1/DVL1/ZER1/SIRT1/BBS7/PSEN1/GSK3A/P | 14 | FALSE | FALSE |
| robust_down | BP | GO:0000054 | ribosomal subunit export from nucleus | 2/1829 | 13/10880 | 0.668704710692787 | 0.938258203184074 | 0.866700765991887 | NPM1/NUP88 | 2 | FALSE | FALSE |
| robust_down | BP | GO:0001886 | endothelial cell morphogenesis | 2/1829 | 13/10880 | 0.668704710692787 | 0.938258203184074 | 0.866700765991887 | ID1/MET | 2 | FALSE | FALSE |
| robust_down | BP | GO:0002281 | macrophage activation involved in immune response | 2/1829 | 13/10880 | 0.668704710692787 | 0.938258203184074 | 0.866700765991887 | PRKCE/TICAM1 | 2 | FALSE | FALSE |
| robust_down | BP | GO:0002755 | MyD88-dependent toll-like receptor signaling pathway | 2/1829 | 13/10880 | 0.668704710692787 | 0.938258203184074 | 0.866700765991887 | IRAK1/TLR4 | 2 | FALSE | FALSE |
| robust_down | BP | GO:0003084 | positive regulation of systemic arterial blood pressure | 2/1829 | 13/10880 | 0.668704710692787 | 0.938258203184074 | 0.866700765991887 | ENG/RHOA | 2 | FALSE | FALSE |
| robust_down | BP | GO:0006027 | glycosaminoglycan catabolic process | 2/1829 | 13/10880 | 0.668704710692787 | 0.938258203184074 | 0.866700765991887 | LYVE1/HYAL2 | 2 | FALSE | FALSE |
| robust_down | BP | GO:0006287 | base-excision repair, gap-filling | 2/1829 | 13/10880 | 0.668704710692787 | 0.938258203184074 | 0.866700765991887 | POLE/POLG | 2 | FALSE | FALSE |
| robust_down | BP | GO:0006465 | signal peptide processing | 2/1829 | 13/10880 | 0.668704710692787 | 0.938258203184074 | 0.866700765991887 | HM13/FURIN | 2 | FALSE | FALSE |
| robust_down | BP | GO:0006817 | phosphate ion transport | 2/1829 | 13/10880 | 0.668704710692787 | 0.938258203184074 | 0.866700765991887 | ATF4/CEBPB | 2 | FALSE | FALSE |
| robust_down | BP | GO:0007379 | segment specification | 2/1829 | 13/10880 | 0.668704710692787 | 0.938258203184074 | 0.866700765991887 | MAFB/OSR1 | 2 | FALSE | FALSE |
| robust_down | BP | GO:0008356 | asymmetric cell division | 2/1829 | 13/10880 | 0.668704710692787 | 0.938258203184074 | 0.866700765991887 | SOX5/PARD3 | 2 | FALSE | FALSE |
| robust_down | BP | GO:0009312 | oligosaccharide biosynthetic process | 2/1829 | 13/10880 | 0.668704710692787 | 0.938258203184074 | 0.866700765991887 | MPDU1/FUT1 | 2 | FALSE | FALSE |
| robust_down | BP | GO:0010457 | centriole-centriole cohesion | 2/1829 | 13/10880 | 0.668704710692787 | 0.938258203184074 | 0.866700765991887 | CNTLN/CEP250 | 2 | FALSE | FALSE |
| robust_down | BP | GO:0016074 | sno(s)RNA metabolic process | 2/1829 | 13/10880 | 0.668704710692787 | 0.938258203184074 | 0.866700765991887 | EXOSC6/FBL | 2 | FALSE | FALSE |
| robust_down | BP | GO:0019184 | nonribosomal peptide biosynthetic process | 2/1829 | 13/10880 | 0.668704710692787 | 0.938258203184074 | 0.866700765991887 | GGT5/SLC1A1 | 2 | FALSE | FALSE |
| robust_down | BP | GO:0030007 | intracellular potassium ion homeostasis | 2/1829 | 13/10880 | 0.668704710692787 | 0.938258203184074 | 0.866700765991887 | YWHAE/ATP1A1 | 2 | FALSE | FALSE |
| robust_down | BP | GO:0030202 | heparin proteoglycan metabolic process | 2/1829 | 13/10880 | 0.668704710692787 | 0.938258203184074 | 0.866700765991887 | NAGLU/SLC10A7 | 2 | FALSE | FALSE |
| robust_down | BP | GO:0030808 | regulation of nucleotide biosynthetic process | 2/1829 | 13/10880 | 0.668704710692787 | 0.938258203184074 | 0.866700765991887 | PID1/ENO1 | 2 | FALSE | FALSE |
| robust_down | BP | GO:0030852 | regulation of granulocyte differentiation | 2/1829 | 13/10880 | 0.668704710692787 | 0.938258203184074 | 0.866700765991887 | RARA/PRDM16 | 2 | FALSE | FALSE |
| robust_down | BP | GO:0031268 | pseudopodium organization | 2/1829 | 13/10880 | 0.668704710692787 | 0.938258203184074 | 0.866700765991887 | CDC42EP2/CDC42EP4 | 2 | FALSE | FALSE |
| robust_down | BP | GO:0031269 | pseudopodium assembly | 2/1829 | 13/10880 | 0.668704710692787 | 0.938258203184074 | 0.866700765991887 | CDC42EP2/CDC42EP4 | 2 | FALSE | FALSE |
| robust_down | BP | GO:0032688 | negative regulation of interferon-beta production | 2/1829 | 13/10880 | 0.668704710692787 | 0.938258203184074 | 0.866700765991887 | MORC3/PTPRS | 2 | FALSE | FALSE |
| robust_down | BP | GO:0033750 | ribosome localization | 2/1829 | 13/10880 | 0.668704710692787 | 0.938258203184074 | 0.866700765991887 | NPM1/NUP88 | 2 | FALSE | FALSE |
| robust_down | BP | GO:0034134 | toll-like receptor 2 signaling pathway | 2/1829 | 13/10880 | 0.668704710692787 | 0.938258203184074 | 0.866700765991887 | TNIP2/IRAK1 | 2 | FALSE | FALSE |
| robust_down | BP | GO:0043201 | response to L-leucine | 2/1829 | 13/10880 | 0.668704710692787 | 0.938258203184074 | 0.866700765991887 | EP300/UBR2 | 2 | FALSE | FALSE |
| robust_down | BP | GO:0044027 | negative regulation of gene expression via chromosomal | 2/1829 | 13/10880 | 0.668704710692787 | 0.938258203184074 | 0.866700765991887 | MECP2/CTCF | 2 | FALSE | FALSE |
| robust_down | BP | GO:0046459 | short-chain fatty acid metabolic process | 2/1829 | 13/10880 | 0.668704710692787 | 0.938258203184074 | 0.866700765991887 | ACSS1/PCK2 | 2 | FALSE | FALSE |
| robust_down | BP | GO:0048368 | lateral mesoderm development | 2/1829 | 13/10880 | 0.668704710692787 | 0.938258203184074 | 0.866700765991887 | TEAD2/NCLN | 2 | FALSE | FALSE |
| robust_down | BP | GO:0050687 | negative regulation of defense response to virus | 2/1829 | 13/10880 | 0.668704710692787 | 0.938258203184074 | 0.866700765991887 | RNF26/ITCH | 2 | FALSE | FALSE |
| robust_down | BP | GO:0051546 | keratinocyte migration | 2/1829 | 13/10880 | 0.668704710692787 | 0.938258203184074 | 0.866700765991887 | EPB41L4B/HAS2 | 2 | FALSE | FALSE |
| robust_down | BP | GO:0060211 | regulation of nuclear-transcribed mRNA poly(A) tail shor | 2/1829 | 13/10880 | 0.668704710692787 | 0.938258203184074 | 0.866700765991887 | ZFP36/PABPC1 | 2 | FALSE | FALSE |
| robust_down | BP | GO:0060213 | positive regulation of nuclear-transcribed mRNA poly(A) | 2/1829 | 13/10880 | 0.668704710692787 | 0.938258203184074 | 0.866700765991887 | ZFP36/PABPC1 | 2 | FALSE | FALSE |
| robust_down | BP | GO:0060644 | mammary gland epithelial cell differentiation | 2/1829 | 13/10880 | 0.668704710692787 | 0.938258203184074 | 0.866700765991887 | PTCH1/CEBPB | 2 | FALSE | FALSE |
| robust_down | BP | GO:0070920 | regulation of regulatory ncRNA processing | 2/1829 | 13/10880 | 0.668704710692787 | 0.938258203184074 | 0.866700765991887 | RIPK1/PRKRA | 2 | FALSE | FALSE |
| robust_down | BP | GO:0071294 | cellular response to zinc ion | 2/1829 | 13/10880 | 0.668704710692787 | 0.938258203184074 | 0.866700765991887 | HVCN1/MT1E | 2 | FALSE | FALSE |
| robust_down | BP | GO:0090266 | regulation of mitotic cell cycle spindle assembly checkpo | 2/1829 | 13/10880 | 0.668704710692787 | 0.938258203184074 | 0.866700765991887 | CDK5RAP2/DUSP1 | 2 | FALSE | FALSE |
| robust_down | BP | GO:0097401 | synaptic vesicle lumen acidification | 2/1829 | 13/10880 | 0.668704710692787 | 0.938258203184074 | 0.866700765991887 | ATP6V0A1/ATP6AP2 | 2 | FALSE | FALSE |
| robust_down | BP | GO:0097699 | vascular endothelial cell response to fluid shear stress | 2/1829 | 13/10880 | 0.668704710692787 | 0.938258203184074 | 0.866700765991887 | PDPK1/PTK2 | 2 | FALSE | FALSE |

| set | ONTOLOGY | ID | Description | GeneRatio | BgRatio | pvalue | p.adjust | qvalue | geneID | Count | contains_NPPA | contains_NPPB |
|---|---|---|---|---|---|---|---|---|---|---|---|---|
| robust_down | BP | GO:0098734 | macromolecule depalmitoylation | 2/1829 | 13/10880 | 0.668704710692787 | 0.938258203184074 | 0.866700765991887 | DESI2/ABHD12 | 2 | FALSE | FALSE |
| robust_down | BP | GO:0110076 | negative regulation of ferroptosis | 2/1829 | 13/10880 | 0.668704710692787 | 0.938258203184074 | 0.866700765991887 | AIFM2/ADGRG1 | 2 | FALSE | FALSE |
| robust_down | BP | GO:1900025 | negative regulation of substrate adhesion-dependent ce | 2/1829 | 13/10880 | 0.668704710692787 | 0.938258203184074 | 0.866700765991887 | CORO1C/ACTN4 | 2 | FALSE | FALSE |
| robust_down | BP | GO:1900371 | regulation of purine nucleotide biosynthetic process | 2/1829 | 13/10880 | 0.668704710692787 | 0.938258203184074 | 0.866700765991887 | PID1/ENO1 | 2 | FALSE | FALSE |
| robust_down | BP | GO:1901029 | negative regulation of mitochondrial outer membrane p | 2/1829 | 13/10880 | 0.668704710692787 | 0.938258203184074 | 0.866700765991887 | SLC25A4/ACAA2 | 2 | FALSE | FALSE |
| robust_down | BP | GO:1901163 | regulation of trophoblast cell migration | 2/1829 | 13/10880 | 0.668704710692787 | 0.938258203184074 | 0.866700765991887 | ACVR1B/TIMP1 | 2 | FALSE | FALSE |
| robust_down | BP | GO:1901623 | regulation of lymphocyte chemotaxis | 2/1829 | 13/10880 | 0.668704710692787 | 0.938258203184074 | 0.866700765991887 | CCL2/ADAM17 | 2 | FALSE | FALSE |
| robust_down | BP | GO:1901739 | regulation of myoblast fusion | 2/1829 | 13/10880 | 0.668704710692787 | 0.938258203184074 | 0.866700765991887 | EHD2/PLEKHO1 | 2 | FALSE | FALSE |
| robust_down | BP | GO:1903504 | regulation of mitotic spindle checkpoint | 2/1829 | 13/10880 | 0.668704710692787 | 0.938258203184074 | 0.866700765991887 | CDK5RAP2/DUSP1 | 2 | FALSE | FALSE |
| robust_down | BP | GO:1904353 | regulation of telomere capping | 2/1829 | 13/10880 | 0.668704710692787 | 0.938258203184074 | 0.866700765991887 | RAD50/TNKS2 | 2 | FALSE | FALSE |
| robust_down | BP | GO:2000831 | regulation of steroid hormone secretion | 2/1829 | 13/10880 | 0.668704710692787 | 0.938258203184074 | 0.866700765991887 | AGTR1/KDM5B | 2 | FALSE | FALSE |
| robust_down | BP | GO:2001169 | regulation of ATP biosynthetic process | 2/1829 | 13/10880 | 0.668704710692787 | 0.938258203184074 | 0.866700765991887 | PID1/ENO1 | 2 | FALSE | FALSE |
| robust_down | BP | GO:0031214 | biomineral tissue development | 18/1829 | 115/10880 | 0.669032416369943 | 0.938258203184074 | 0.866700765991887 | PTH1R/KLF10/RXRA/ATF4/LGR4/BMP2/RFLNB/SMAD3/ | 18 | FALSE | FALSE |
| robust_down | BP | GO:0014909 | smooth muscle cell migration | 10/1829 | 65/10880 | 0.671912708953632 | 0.938258203184074 | 0.866700765991887 | LPAR1/FOXO4/PDGFRB/GNA12/ADAMTS1/XBP1/PDGFB/ | 10 | FALSE | FALSE |
| robust_down | BP | GO:0032206 | positive regulation of telomere maintenance | 10/1829 | 65/10880 | 0.671912708953632 | 0.938258203184074 | 0.866700765991887 | KLF4/HNRNPA2B1/MAPKAPK5/MAP3K4/TCP1/GNL3/RA | 10 | FALSE | FALSE |
| robust_down | BP | GO:0000462 | maturation of SSU-rRNA from tricistronic rRNA transcrip | 5/1829 | 33/10880 | 0.672248195896562 | 0.938258203184074 | 0.866700765991887 | DHX37/TBL3/RCL1/NGDN/RRS1 | 5 | FALSE | FALSE |
| robust_down | BP | GO:0006515 | protein quality control for misfolded or incompletely sy | 5/1829 | 33/10880 | 0.672248195896562 | 0.938258203184074 | 0.866700765991887 | RXRA/RARA/NCOA3/ZER1/LONP2 | 5 | FALSE | FALSE |
| robust_down | BP | GO:0006584 | catecholamine metabolic process | 5/1829 | 33/10880 | 0.672248195896562 | 0.938258203184074 | 0.866700765991887 | EPAS1/PDE1B/SLC1A1/NR4A2/PNMT | 5 | FALSE | FALSE |
| robust_down | BP | GO:0006692 | prostanoid metabolic process | 5/1829 | 33/10880 | 0.672248195896562 | 0.938258203184074 | 0.866700765991887 | AKR1C1/SIRT1/AKR1C3/ACOX1/TNFRSF1A | 5 | FALSE | FALSE |
| robust_down | BP | GO:0009712 | catechol-containing compound metabolic process | 5/1829 | 33/10880 | 0.672248195896562 | 0.938258203184074 | 0.866700765991887 | EPAS1/PDE1B/SLC1A1/NR4A2/PNMT | 5 | FALSE | FALSE |
| robust_down | BP | GO:0032613 | interleukin-10 production | 5/1829 | 33/10880 | 0.672248195896562 | 0.938258203184074 | 0.866700765991887 | BCL3/VSIR/TNFRSF21/TRIB2/TLR4 | 5 | FALSE | FALSE |
| robust_down | BP | GO:0032653 | regulation of interleukin-10 production | 5/1829 | 33/10880 | 0.672248195896562 | 0.938258203184074 | 0.866700765991887 | BCL3/VSIR/TNFRSF21/TRIB2/TLR4 | 5 | FALSE | FALSE |
| robust_down | BP | GO:0050906 | detection of stimulus involved in sensory perception | 5/1829 | 33/10880 | 0.672248195896562 | 0.938258203184074 | 0.866700765991887 | TMEM87A/CEP250/AZGP1/RGS9BP/BEST1 | 5 | FALSE | FALSE |
| robust_down | BP | GO:0060218 | hematopoietic stem cell differentiation | 5/1829 | 33/10880 | 0.672248195896562 | 0.938258203184074 | 0.866700765991887 | SETD1A/CHD2/XRCC5/ITCH/HSPA9 | 5 | FALSE | FALSE |
| robust_down | BP | GO:0071548 | response to dexamethasone | 5/1829 | 33/10880 | 0.672248195896562 | 0.938258203184074 | 0.866700765991887 | SERPINF1/PCK2/ERRFI1/ABCB1/FOXO3 | 5 | FALSE | FALSE |
| robust_down | BP | GO:0170034 | L-amino acid biosynthetic process | 5/1829 | 33/10880 | 0.672248195896562 | 0.938258203184074 | 0.866700765991887 | GLUL/GLUD1/MTHFR/GOT1/MTHFD1 | 5 | FALSE | FALSE |
| robust_down | BP | GO:1901797 | negative regulation of signal transduction by p53 class | 5/1829 | 33/10880 | 0.672248195896562 | 0.938258203184074 | 0.866700765991887 | ZNF385A/KDM1A/SNAI1/RRN3/SIRT1 | 5 | FALSE | FALSE |
| robust_down | BP | GO:1903018 | regulation of glycoprotein metabolic process | 5/1829 | 33/10880 | 0.672248195896562 | 0.938258203184074 | 0.866700765991887 | CST3/SOAT1/ACER2/RAMP1/TM9SF2 | 5 | FALSE | FALSE |
| robust_down | BP | GO:1905953 | negative regulation of lipid localization | 5/1829 | 33/10880 | 0.672248195896562 | 0.938258203184074 | 0.866700765991887 | IRS2/ABCA1/PPARG/NFKBIA/ABCG1 | 5 | FALSE | FALSE |
| robust_down | BP | GO:0009185 | ribonucleoside diphosphate metabolic process | 17/1829 | 109/10880 | 0.672554950333991 | 0.938258203184074 | 0.866700765991887 | NUPR1/EP300/ENO1/CASK/FOXK2/CMPK1/PSEN1/FOXK | 17 | FALSE | FALSE |
| robust_down | BP | GO:0006839 | mitochondrial transport | 13/1829 | 84/10880 | 0.673318928712306 | 0.938258203184074 | 0.866700765991887 | SLC25A13/SLC25A4/SLC25A20/BNIP3L/CPT1A/PSEN1/S | 13 | FALSE | FALSE |
| robust_down | BP | GO:0030595 | leukocyte chemotaxis | 21/1829 | 134/10880 | 0.673978090483312 | 0.938258203184074 | 0.866700765991887 | MMP2/C3/CSF1/ANXA1/RAC1/DUSP1/DPP4/PLEC/LYST/ | 21 | FALSE | FALSE |
| robust_down | BP | GO:0008016 | regulation of heart contraction | 26/1829 | 165/10880 | 0.674153800100074 | 0.938258203184074 | 0.866700765991887 | SREBF1/JUP/ADA/KCNIP2/EPAS1/CACNA1H/AKAP9/THR | 26 | FALSE | FALSE |
| robust_down | BP | GO:0031297 | replication fork processing | 7/1829 | 46/10880 | 0.674368894816104 | 0.938258203184074 | 0.866700765991887 | WRN/RBBP8/RFWD3/SAMHD1/TP53BP1/EXD2/RAD50 | 7 | FALSE | FALSE |
| robust_down | BP | GO:0120192 | tight junction assembly | 7/1829 | 46/10880 | 0.674368894816104 | 0.938258203184074 | 0.866700765991887 | SNAI1/RAC1/ACVRL1/EPHA2/RPS6/PARD3/NPHP4 | 7 | FALSE | FALSE |
| robust_down | BP | GO:1903146 | regulation of autophagy of mitochondrion | 7/1829 | 46/10880 | 0.674368894816104 | 0.938258203184074 | 0.866700765991887 | SREBF1/SLC25A4/BNIP3L/GSK3A/BNIP3/PPTC7/HTT | 7 | FALSE | FALSE |
| robust_down | BP | GO:1902904 | negative regulation of supramolecular fiber organization | 20/1829 | 128/10880 | 0.677013277608559 | 0.938258203184074 | 0.866700765991887 | GSN/WASF2/EPS8/CORO2B/ARHGAP6/TMOD3/PRKCD/L | 20 | FALSE | FALSE |
| robust_down | BP | GO:0002673 | regulation of acute inflammatory response | 3/1829 | 20/10880 | 0.677701733407942 | 0.938258203184074 | 0.866700765991887 | C3/PTGER3/ASH1L | 3 | FALSE | FALSE |
| robust_down | BP | GO:0003081 | regulation of systemic arterial blood pressure by renin-a | 3/1829 | 20/10880 | 0.677701733407942 | 0.938258203184074 | 0.866700765991887 | AGTR1/ATP6AP2/RHOA | 3 | FALSE | FALSE |
| robust_down | BP | GO:0003309 | type B pancreatic cell differentiation | 3/1829 | 20/10880 | 0.677701733407942 | 0.938258203184074 | 0.866700765991887 | RHEB/PDPK1/GSK3A | 3 | FALSE | FALSE |
| robust_down | BP | GO:0003401 | axis elongation | 3/1829 | 20/10880 | 0.677701733407942 | 0.938258203184074 | 0.866700765991887 | SPRY2/AREG/RDH10 | 3 | FALSE | FALSE |
| robust_down | BP | GO:0007549 | sex-chromosome dosage compensation | 3/1829 | 20/10880 | 0.677701733407942 | 0.938258203184074 | 0.866700765991887 | HNRNPK/HNRNPU/SPEN | 3 | FALSE | FALSE |
| robust_down | BP | GO:0009048 | dosage compensation by inactivation of X chromosome | 3/1829 | 20/10880 | 0.677701733407942 | 0.938258203184074 | 0.866700765991887 | HNRNPK/HNRNPU/SPEN | 3 | FALSE | FALSE |
| robust_down | BP | GO:0009595 | detection of biotic stimulus | 3/1829 | 20/10880 | 0.677701733407942 | 0.938258203184074 | 0.866700765991887 | NR4A1/TLR4/C4B | 3 | FALSE | FALSE |
| robust_down | BP | GO:0009648 | photoperiodism | 3/1829 | 20/10880 | 0.677701733407942 | 0.938258203184074 | 0.866700765991887 | USP2/PPP1CC/PER1 | 3 | FALSE | FALSE |
| robust_down | BP | GO:0010526 | transposable element silencing | 3/1829 | 20/10880 | 0.677701733407942 | 0.938258203184074 | 0.866700765991887 | ZFP92/UBR2/TDRD9 | 3 | FALSE | FALSE |
| robust_down | BP | GO:0010971 | positive regulation of G2/M transition of mitotic cell cycl | 3/1829 | 20/10880 | 0.677701733407942 | 0.938258203184074 | 0.866700765991887 | PBX1/RAB11A/BRD4 | 3 | FALSE | FALSE |
| robust_down | BP | GO:0016237 | microautophagy | 3/1829 | 20/10880 | 0.677701733407942 | 0.938258203184074 | 0.866700765991887 | SNX30/ULK1/ATG2B | 3 | FALSE | FALSE |
| robust_down | BP | GO:0019985 | translesion synthesis | 3/1829 | 20/10880 | 0.677701733407942 | 0.938258203184074 | 0.866700765991887 | REV1/USP1/MAD2L2 | 3 | FALSE | FALSE |
| robust_down | BP | GO:0031145 | anaphase-promoting complex-dependent catabolic proc | 3/1829 | 20/10880 | 0.677701733407942 | 0.938258203184074 | 0.866700765991887 | ANAPC5/CDK2/ANAPC1 | 3 | FALSE | FALSE |
| robust_down | BP | GO:0032107 | regulation of response to nutrient levels | 3/1829 | 20/10880 | 0.677701733407942 | 0.938258203184074 | 0.866700765991887 | RXRA/FBN1/KANK2 | 3 | FALSE | FALSE |
| robust_down | BP | GO:0032197 | retrotransposition | 3/1829 | 20/10880 | 0.677701733407942 | 0.938258203184074 | 0.866700765991887 | ZFP92/UBR2/TDRD9 | 3 | FALSE | FALSE |
| robust_down | BP | GO:0036092 | phosphatidylinositol-3-phosphate biosynthetic process | 3/1829 | 20/10880 | 0.677701733407942 | 0.938258203184074 | 0.866700765991887 | PIK3R4/PIK3CB/OCRL | 3 | FALSE | FALSE |
| robust_down | BP | GO:0045722 | positive regulation of gluconeogenesis | 3/1829 | 20/10880 | 0.677701733407942 | 0.938258203184074 | 0.866700765991887 | FOXO1/SIRT1/PPP4R3B | 3 | FALSE | FALSE |
| robust_down | BP | GO:0048025 | negative regulation of mRNA splicing, via spliceosome | 3/1829 | 20/10880 | 0.677701733407942 | 0.938258203184074 | 0.866700765991887 | PTBP1/NPM1/HNRNPK | 3 | FALSE | FALSE |
| robust_down | BP | GO:0050650 | chondroitin sulfate proteoglycan biosynthetic process | 3/1829 | 20/10880 | 0.677701733407942 | 0.938258203184074 | 0.866700765991887 | CHST7/CSGALNACT2/CHST3 | 3 | FALSE | FALSE |
| robust_down | BP | GO:0061097 | regulation of protein tyrosine kinase activity | 3/1829 | 20/10880 | 0.677701733407942 | 0.938258203184074 | 0.866700765991887 | GPRC5A/ZFYVE28/ERRFI1 | 3 | FALSE | FALSE |
| robust_down | BP | GO:0110110 | positive regulation of animal organ morphogenesis | 3/1829 | 20/10880 | 0.677701733407942 | 0.938258203184074 | 0.866700765991887 | CSF1/BMP2/MSX1 | 3 | FALSE | FALSE |
| robust_down | BP | GO:1900117 | regulation of execution phase of apoptosis | 3/1829 | 20/10880 | 0.677701733407942 | 0.938258203184074 | 0.866700765991887 | RIPK1/ZC3H12A/TNFRSF1A | 3 | FALSE | FALSE |
| robust_down | BP | GO:1901223 | negative regulation of non-canonical NF-kappaB signal t | 3/1829 | 20/10880 | 0.677701733407942 | 0.938258203184074 | 0.866700765991887 | RELA/ZC3H12A/LITAF | 3 | FALSE | FALSE |
| robust_down | BP | GO:1902455 | negative regulation of stem cell population maintenance | 3/1829 | 20/10880 | 0.677701733407942 | 0.938258203184074 | 0.866700765991887 | ING1/SAP30/BRMS1 | 3 | FALSE | FALSE |
| robust_down | BP | GO:1903579 | negative regulation of ATP metabolic process | 3/1829 | 20/10880 | 0.677701733407942 | 0.938258203184074 | 0.866700765991887 | PID1/NUPR1/GIT1 | 3 | FALSE | FALSE |

| set | ONTOLOGY | ID | Description | GeneRatio | BgRatio | pvalue | p.adjust | qvalue | geneID | Count | contains_NPPA | contains_NPPB |
|---|---|---|---|---|---|---|---|---|---|---|---|---|
| robust_down | BP | GO:1904036 | negative regulation of epithelial cell apoptotic process | 3/1829 | 20/10880 | 0.677701733407942 | 0.938258203184074 | 0.866700765991887 | NUPR1/NPC1/ITGB3BP | 3 | FALSE | FALSE |
| robust_down | BP | GO:2000738 | positive regulation of stem cell differentiation | 3/1829 | 20/10880 | 0.677701733407942 | 0.938258203184074 | 0.866700765991887 | SOX17/SOX5/NR5A2 | 3 | FALSE | FALSE |
| robust_down | BP | GO:0006821 | chloride transport | 9/1829 | 59/10880 | 0.678951656908534 | 0.939736204149791 | 0.868066045362509 | CLCN7/SLC1A1/LRRC8A/SLC4A2/ABCB1/SLC12A7/CLCC1 | 9 | FALSE | FALSE |
| robust_down | BP | GO:0048638 | regulation of developmental growth | 35/1829 | 221/10880 | 0.6796654625653 | 0.940471570515304 | 0.868745328090985 | MUSK/PTCH1/PTPRS/CPNE8/NACA/ACACB/CSF1/TGFBR | 35 | FALSE | FALSE |
| robust_down | BP | GO:0098655 | monoatomic cation transmembrane transport | 80/1829 | 496/10880 | 0.679860302801564 | 0.940488628278244 | 0.868761084922267 | SCARA5/CLCN7/SLC9A7/CALHM2/ATP6V0A1/MCOLN1/S | 80 | FALSE | FALSE |
| robust_down | BP | GO:0006888 | endoplasmic reticulum to Golgi vesicle-mediated transp | 19/1829 | 122/10880 | 0.680282188070588 | 0.940819676631171 | 0.869066885457864 | GAS1/STX5/ZW10/SEC22B/PREB/RINT1/ERGIC1/SEC24C | 19 | FALSE | FALSE |
| robust_down | BP | GO:0001539 | cilium or flagellum-dependent cell motility | 11/1829 | 72/10880 | 0.684482370251324 | 0.944636635424316 | 0.872592739107266 | TTLL5/PLTP/APOB/CCNYL1/CFAP77/POC1B/ASH1L/VPS1 | 11 | FALSE | FALSE |
| robust_down | BP | GO:0060285 | cilium-dependent cell motility | 11/1829 | 72/10880 | 0.684482370251324 | 0.944636635424316 | 0.872592739107266 | TTLL5/PLTP/APOB/CCNYL1/CFAP77/POC1B/ASH1L/VPS1 | 11 | FALSE | FALSE |
| robust_down | BP | GO:0140238 | presynaptic endocytosis | 11/1829 | 72/10880 | 0.684482370251324 | 0.944636635424316 | 0.872592739107266 | AP2A2/RAC1/SYT7/STON1/AP3S2/ITSN2/ACTB/SNX9/FC | 11 | FALSE | FALSE |
| robust_down | BP | GO:0001756 | somitogenesis | 6/1829 | 40/10880 | 0.685143021874962 | 0.944636635424316 | 0.872592739107266 | EP300/SMAD3/PALB2/PSEN1/SMAD4/RBPJ | 6 | FALSE | FALSE |
| robust_down | BP | GO:0002711 | positive regulation of T cell mediated immunity | 6/1829 | 40/10880 | 0.685143021874962 | 0.944636635424316 | 0.872592739107266 | MALT1/CD55/AZGP1/IL1R1/IL18R1/NECTIN2 | 6 | FALSE | FALSE |
| robust_down | BP | GO:0045214 | sarcomere organization | 6/1829 | 40/10880 | 0.685143021874962 | 0.944636635424316 | 0.872592739107266 | CSRP2/MYH6/PLEC/PRKD1/FLII/CSRP1 | 6 | FALSE | FALSE |
| robust_down | BP | GO:0045454 | cell redox homeostasis | 6/1829 | 40/10880 | 0.685143021874962 | 0.944636635424316 | 0.872592739107266 | HVCN1/TXNRD3/ERO1B/PRDX6/NFE2L1/GIT1 | 6 | FALSE | FALSE |
| robust_down | BP | GO:0060350 | endochondral bone morphogenesis | 6/1829 | 40/10880 | 0.685143021874962 | 0.944636635424316 | 0.872592739107266 | RARA/TSKU/TGFBR2/MMP14/NPR2/ALPL | 6 | FALSE | FALSE |
| robust_down | BP | GO:0060425 | lung morphogenesis | 6/1829 | 40/10880 | 0.685143021874962 | 0.944636635424316 | 0.872592739107266 | SPRY2/ID1/CTSH/TGFBR2/DLG5/RDH10 | 6 | FALSE | FALSE |
| robust_down | BP | GO:1905168 | positive regulation of double-strand break repair via h | 6/1829 | 40/10880 | 0.685143021874962 | 0.944636635424316 | 0.872592739107266 | CREBBP/EPC1/TRRAP/ACTB/MDC1/HELQ | 6 | FALSE | FALSE |
| robust_down | BP | GO:0009259 | ribonucleotide metabolic process | 45/1829 | 283/10880 | 0.685156562650654 | 0.944636635424316 | 0.872592739107266 | PID1/NUPR1/DPYD/EP300/ADA/RFK/ENO1/MT-ND1/NU | 45 | FALSE | FALSE |
| robust_down | BP | GO:1902749 | regulation of cell cycle G2/M phase transition | 14/1829 | 91/10880 | 0.685241945122471 | 0.944636635424316 | 0.872592739107266 | RBBP8/FOXO4/STK35/PBX1/NPM1/FOXN3/CDK2/RINT1 | 14 | FALSE | FALSE |
| robust_down | BP | GO:0002275 | myeloid cell activation involved in immune response | 8/1829 | 53/10880 | 0.687184008870502 | 0.945151945935956 | 0.873068748817223 | GATA2/ANXA3/PDPK1/STXBP3/PRKCE/VAMP8/BCR/TIC | 8 | FALSE | FALSE |
| robust_down | BP | GO:0007585 | respiratory gaseous exchange by respiratory system | 8/1829 | 53/10880 | 0.687184008870502 | 0.945151945935956 | 0.873068748817223 | NLGN2/MAFB/MECP2/NR4A2/YWHAZ/ZFAND5/ELN/MA | 8 | FALSE | FALSE |
| robust_down | BP | GO:0031341 | regulation of cell killing | 8/1829 | 53/10880 | 0.687184008870502 | 0.945151945935956 | 0.873068748817223 | ICAM1/CD55/AZGP1/CFH/ARRB2/SERPINB9/NECTIN2/N | 8 | FALSE | FALSE |
| robust_down | BP | GO:0000910 | cytokinesis | 21/1829 | 135/10880 | 0.687625725260386 | 0.945151945935956 | 0.873068748817223 | PKP4/AHCTF1/CECR2/PIK3R4/IST1/PLEC/RAB11A/CSP | 21 | FALSE | FALSE |
| robust_down | BP | GO:0000086 | G2/M transition of mitotic cell cycle | 17/1829 | 110/10880 | 0.687643080211075 | 0.945151945935956 | 0.873068748817223 | RBBP8/FOXO4/STK35/PBX1/FOXN3/PPM1D/CDK2/RINT | 17 | FALSE | FALSE |
| robust_down | BP | GO:0048639 | positive regulation of developmental growth | 17/1829 | 110/10880 | 0.687643080211075 | 0.945151945935956 | 0.873068748817223 | CPNE8/NACA/ACACB/CSF1/TGFBR3/SHTN1/IST1/ITSN2 | 17 | FALSE | FALSE |
| robust_down | BP | GO:0000038 | very long-chain fatty acid metabolic process | 4/1829 | 27/10880 | 0.68818360200887 | 0.945151945935956 | 0.873068748817223 | HSD17B4/SLC27A4/ACSL1/ACOX1 | 4 | FALSE | FALSE |
| robust_down | BP | GO:0001990 | regulation of systemic arterial blood pressure by hormo | 4/1829 | 27/10880 | 0.68818360200887 | 0.945151945935956 | 0.873068748817223 | AGTR1/ECE1/ATP6AP2/RHOA | 4 | FALSE | FALSE |
| robust_down | BP | GO:0002431 | Fc receptor mediated stimulatory signaling pathway | 4/1829 | 27/10880 | 0.68818360200887 | 0.945151945935956 | 0.873068748817223 | PRKCD/YES1/PTK2/PRKCE | 4 | FALSE | FALSE |
| robust_down | BP | GO:0006516 | glycoprotein catabolic process | 4/1829 | 27/10880 | 0.68818360200887 | 0.945151945935956 | 0.873068748817223 | MAN1A1/CST3/EDEM2/NAGLU | 4 | FALSE | FALSE |
| robust_down | BP | GO:0034067 | protein localization to Golgi apparatus | 4/1829 | 27/10880 | 0.68818360200887 | 0.945151945935956 | 0.873068748817223 | RIPOR1/SYS1/VPS13A/OPTN | 4 | FALSE | FALSE |
| robust_down | BP | GO:0071901 | negative regulation of protein serine/threonine kinase a | 4/1829 | 27/10880 | 0.68818360200887 | 0.945151945935956 | 0.873068748817223 | DUSP1/AIDA/HIPK3/DNAJA1 | 4 | FALSE | FALSE |
| robust_down | BP | GO:1903170 | negative regulation of calcium ion transmembrane trans | 4/1829 | 27/10880 | 0.68818360200887 | 0.945151945935956 | 0.873068748817223 | PPP3CA/FMR1/YWHAE/SESTD1 | 4 | FALSE | FALSE |
| robust_down | BP | GO:1903421 | regulation of synaptic vesicle recycling | 4/1829 | 27/10880 | 0.68818360200887 | 0.945151945935956 | 0.873068748817223 | RAC1/SYT7/ACTB/SNX9 | 4 | FALSE | FALSE |
| robust_down | BP | GO:0042752 | regulation of circadian rhythm | 13/1829 | 85/10880 | 0.690374522724246 | 0.947655811294097 | 0.875381653747312 | KLF10/ADA/GNAQ/USP2/PPP1CC/ADCY1/GNA11/NONO | 13 | FALSE | FALSE |
| robust_down | BP | GO:0050000 | chromosome localization | 13/1829 | 85/10880 | 0.690374522724246 | 0.947655811294097 | 0.875381653747312 | ZW10/SIRT1/RAB11A/HNRNPU/SEH1L/CHMP3/DCTN2/S | 13 | FALSE | FALSE |
| robust_down | BP | GO:0007059 | chromosome segregation | 48/1829 | 302/10880 | 0.690670881518831 | 0.947785701516464 | 0.875501637729162 | GPSM2/STAG1/ZW10/STAG2/CDK5RAP2/DIS3L2/CCDC6 | 48 | FALSE | FALSE |
| robust_down | BP | GO:1902600 | proton transmembrane transport | 20/1829 | 129/10880 | 0.690900987585474 | 0.947785701516464 | 0.875501637729162 | CLCN7/SLC9A7/ATP6V0A1/SLC45A4/MT-ND1/SLC25A13/ | 20 | FALSE | FALSE |
| robust_down | BP | GO:0071496 | cellular response to external stimulus | 10/1829 | 66/10880 | 0.691204864408863 | 0.947785701516464 | 0.875501637729162 | LTBR/TEK/TMEM87A/BCL10/PLEC/ABCB1/GOT1/TLR4/B | 10 | FALSE | FALSE |
| robust_down | BP | GO:1904019 | epithelial cell apoptotic process | 10/1829 | 66/10880 | 0.691204864408863 | 0.947785701516464 | 0.875501637729162 | GSN/NUPR1/NFKBIZ/NPC1/ANXA2/TGFBR2/KRT8/ITGB3 | 10 | FALSE | FALSE |
| robust_down | BP | GO:0010821 | regulation of mitochondrion organization | 16/1829 | 104/10880 | 0.691810560845777 | 0.948363878701327 | 0.876035719506757 | DCN/PID1/EP300/TMEM135/VAT1/MFF/SLC25A4/PPAR | 16 | FALSE | FALSE |
| robust_down | BP | GO:0031400 | negative regulation of protein modification process | 28/1829 | 179/10880 | 0.693618675351619 | 0.950589636725238 | 0.878091727306837 | GPRC5A/RELA/SPRY2/PTPN13/TPPP/UBXN1/NPM1/RPL5 | 28 | FALSE | FALSE |
| robust_down | BP | GO:0002526 | acute inflammatory response | 7/1829 | 47/10880 | 0.696970044502825 | 0.952321394920541 | 0.879691410794057 | NUPR1/CTNNBIP1/C3/CEBPB/F8/PTGER3/ASH1L | 7 | FALSE | FALSE |
| robust_down | BP | GO:1903036 | positive regulation of response to wounding | 7/1829 | 47/10880 | 0.696970044502825 | 0.952321394920541 | 0.879691410794057 | THBD/ANXA1/PTK2/XBP1/PRKCE/RREB1/CD36 | 7 | FALSE | FALSE |
| robust_down | BP | GO:0002347 | response to tumor cell | 5/1829 | 34/10880 | 0.698694219758506 | 0.952321394920541 | 0.879691410794057 | KLF4/RELA/ADAM15/NECTIN2/RBMS3 | 5 | FALSE | FALSE |
| robust_down | BP | GO:0007622 | rhythmic behavior | 5/1829 | 34/10880 | 0.698694219758506 | 0.952321394920541 | 0.879691410794057 | ADA/EGR1/USP2/NR1D1/NAGLU | 5 | FALSE | FALSE |
| robust_down | BP | GO:0046530 | photoreceptor cell differentiation | 5/1829 | 34/10880 | 0.698694219758506 | 0.952321394920541 | 0.879691410794057 | MYO7A/TOPORS/NAGLU/IFT140/NPHP4 | 5 | FALSE | FALSE |
| robust_down | BP | GO:0030641 | regulation of cellular pH | 9/1829 | 60/10880 | 0.698927282174782 | 0.952321394920541 | 0.879691410794057 | SLC9A7/ATP6V0A1/SLC4A7/HVCN1/SLC4A2/ATP6AP2/T | 9 | FALSE | FALSE |
| robust_down | BP | GO:0006873 | intracellular monoatomic ion homeostasis | 55/1829 | 346/10880 | 0.700026194724055 | 0.952321394920541 | 0.879691410794057 | SCARA5/PTH1R/SLC9A7/ATP6V0A1/MCOLN1/ATF4/ANK | 55 | FALSE | FALSE |
| robust_down | BP | GO:0051052 | regulation of DNA metabolic process | 61/1829 | 383/10880 | 0.701991116452784 | 0.952321394920541 | 0.879691410794057 | BRPF3/KLF4/STAT6/EGFR/KDM1A/WRN/CREBBP/JADE3 | 61 | FALSE | FALSE |
| robust_down | BP | GO:0048145 | regulation of fibroblast proliferation | 11/1829 | 73/10880 | 0.702515580887126 | 0.952321394920541 | 0.879691410794057 | NUPR1/MORC3/EGFR/SKI/PDGFRA/ZMIZ1/DHX9/LIG4/T | 11 | FALSE | FALSE |
| robust_down | BP | GO:1903321 | negative regulation of protein modification by small pro | 11/1829 | 73/10880 | 0.702515580887126 | 0.952321394920541 | 0.879691410794057 | RELA/SPRY2/UBXN1/RPL5/MAD2L2/ARRB2/PRKCE/PPI | 11 | FALSE | FALSE |
| robust_down | BP | GO:0072175 | epithelial tube formation | 16/1829 | 105/10880 | 0.706791443145504 | 0.952321394920541 | 0.879691410794057 | BRD2/PTCH1/SKI/CECR2/RGMA/MMRN2/RARA/BCL10/I | 16 | FALSE | FALSE |
| robust_down | BP | GO:0003015 | heart process | 32/1829 | 205/10880 | 0.706896467851723 | 0.952321394920541 | 0.879691410794057 | GSN/SREBF1/JUP/ADA/KCNIP2/EPAS1/CACNA1H/SCN3 | 32 | FALSE | FALSE |
| robust_down | BP | GO:0002028 | regulation of sodium ion transport | 8/1829 | 54/10880 | 0.707910534823222 | 0.952321394920541 | 0.879691410794057 | WNK3/OSR1/PRKCE/ATP1A1/GPD1L/UTRN/PER1/ACTN4 | 8 | FALSE | FALSE |
| robust_down | BP | GO:0007004 | telomere maintenance via telomerase | 8/1829 | 54/10880 | 0.707910534823222 | 0.952321394920541 | 0.879691410794057 | TNKS1BP1/XRCC5/TCP1/HNRNPU/RFC1/RAD50/CCT7/TN | 8 | FALSE | FALSE |
| robust_down | BP | GO:0034605 | cellular response to heat | 8/1829 | 54/10880 | 0.707910534823222 | 0.952321394920541 | 0.879691410794057 | SCARA5/CREBBP/EP300/SIRT1/DAXX/CLPB/IRAK1/YWHA | 8 | FALSE | FALSE |
| robust_down | BP | GO:0045912 | negative regulation of carbohydrate metabolic process | 6/1829 | 41/10880 | 0.708841985052025 | 0.952321394920541 | 0.879691410794057 | NUPR1/EP300/GSK3A/INPP5K/GIT1/AP2A1 | 6 | FALSE | FALSE |
| robust_down | BP | GO:0170041 | non-proteinogenic amino acid metabolic process | 6/1829 | 41/10880 | 0.708841985052025 | 0.952321394920541 | 0.879691410794057 | DPYD/MPST/MTHFR/MTHFD1/NOX4/CTH | 6 | FALSE | FALSE |
| robust_down | BP | GO:1901524 | regulation of mitophagy | 6/1829 | 41/10880 | 0.708841985052025 | 0.952321394920541 | 0.879691410794057 | SREBF1/SLC25A4/BNIP3L/GSK3A/PPTC7/HTT | 6 | FALSE | FALSE |
| robust_down | BP | GO:0000290 | deadenylation-dependent decapping of nuclear-transcr | 2/1829 | 14/10880 | 0.709083491315895 | 0.952321394920541 | 0.879691410794057 | FMR1/PATL1 | 2 | FALSE | FALSE |
| robust_down | BP | GO:0001732 | formation of cytoplasmic translation initiation complex | 2/1829 | 14/10880 | 0.709083491315895 | 0.952321394920541 | 0.879691410794057 | EIF3B/EIF3M | 2 | FALSE | FALSE |
| robust_down | BP | GO:0006026 | aminoglycan catabolic process | 2/1829 | 14/10880 | 0.709083491315895 | 0.952321394920541 | 0.879691410794057 | LYVE1/HYAL2 | 2 | FALSE | FALSE |
| robust_down | BP | GO:0006206 | pyrimidine nucleobase metabolic process | 2/1829 | 14/10880 | 0.709083491315895 | 0.952321394920541 | 0.879691410794057 | DPYD/CMPK1 | 2 | FALSE | FALSE |

| set | ONTOLOGY | ID | Description | GeneRatio | BgRatio | pvalue | p.adjust | qvalue | geneID | Count | contains_NPPA | contains_NPPB |
|---|---|---|---|---|---|---|---|---|---|---|---|---|
| robust_down | BP | GO:0006271 | DNA strand elongation involved in DNA replication | 2/1829 | 14/10880 | 0.709083491315895 | 0.952321394920541 | 0.879691410794057 | POLE/POLA1 | 2 | FALSE | FALSE |
| robust_down | BP | GO:0006555 | methionine metabolic process | 2/1829 | 14/10880 | 0.709083491315895 | 0.952321394920541 | 0.879691410794057 | MTHFR/MTHFD1 | 2 | FALSE | FALSE |
| robust_down | BP | GO:0006706 | steroid catabolic process | 2/1829 | 14/10880 | 0.709083491315895 | 0.952321394920541 | 0.879691410794057 | HSD17B11/SNX17 | 2 | FALSE | FALSE |
| robust_down | BP | GO:0009151 | purine deoxyribonucleotide metabolic process | 2/1829 | 14/10880 | 0.709083491315895 | 0.952321394920541 | 0.879691410794057 | ADA/SAMHD1 | 2 | FALSE | FALSE |
| robust_down | BP | GO:0009208 | pyrimidine ribonucleoside triphosphate metabolic proce | 2/1829 | 14/10880 | 0.709083491315895 | 0.952321394920541 | 0.879691410794057 | AK3/UCK1 | 2 | FALSE | FALSE |
| robust_down | BP | GO:0009713 | catechol-containing compound biosynthetic process | 2/1829 | 14/10880 | 0.709083491315895 | 0.952321394920541 | 0.879691410794057 | NR4A2/PNMT | 2 | FALSE | FALSE |
| robust_down | BP | GO:0010818 | T cell chemotaxis | 2/1829 | 14/10880 | 0.709083491315895 | 0.952321394920541 | 0.879691410794057 | PLEC/ADAM17 | 2 | FALSE | FALSE |
| robust_down | BP | GO:0015802 | basic amino acid transport | 2/1829 | 14/10880 | 0.709083491315895 | 0.952321394920541 | 0.879691410794057 | SLC7A6/SLC7A1 | 2 | FALSE | FALSE |
| robust_down | BP | GO:0021846 | cell proliferation in forebrain | 2/1829 | 14/10880 | 0.709083491315895 | 0.952321394920541 | 0.879691410794057 | PCM1/CEP120 | 2 | FALSE | FALSE |
| robust_down | BP | GO:0031571 | mitotic G1 DNA damage checkpoint signaling | 2/1829 | 14/10880 | 0.709083491315895 | 0.952321394920541 | 0.879691410794057 | CDK2/RFWD3 | 2 | FALSE | FALSE |
| robust_down | BP | GO:0034333 | adherens junction assembly | 2/1829 | 14/10880 | 0.709083491315895 | 0.952321394920541 | 0.879691410794057 | DLG5/ACTB | 2 | FALSE | FALSE |
| robust_down | BP | GO:0035022 | positive regulation of Rac protein signal transduction | 2/1829 | 14/10880 | 0.709083491315895 | 0.952321394920541 | 0.879691410794057 | TEK/PIK3CB | 2 | FALSE | FALSE |
| robust_down | BP | GO:0035542 | regulation of SNARE complex assembly | 2/1829 | 14/10880 | 0.709083491315895 | 0.952321394920541 | 0.879691410794057 | ANKRD27/TGFBRAP1 | 2 | FALSE | FALSE |
| robust_down | BP | GO:0035672 | oligopeptide transmembrane transport | 2/1829 | 14/10880 | 0.709083491315895 | 0.952321394920541 | 0.879691410794057 | MFSD1/ABCC4 | 2 | FALSE | FALSE |
| robust_down | BP | GO:0042423 | catecholamine biosynthetic process | 2/1829 | 14/10880 | 0.709083491315895 | 0.952321394920541 | 0.879691410794057 | NR4A2/PNMT | 2 | FALSE | FALSE |
| robust_down | BP | GO:0042537 | benzene-containing compound metabolic process | 2/1829 | 14/10880 | 0.709083491315895 | 0.952321394920541 | 0.879691410794057 | CYP4B1/GSTM4 | 2 | FALSE | FALSE |
| robust_down | BP | GO:0042745 | circadian sleep/wake cycle | 2/1829 | 14/10880 | 0.709083491315895 | 0.952321394920541 | 0.879691410794057 | ADA/NR1D1 | 2 | FALSE | FALSE |
| robust_down | BP | GO:0042795 | snRNA transcription by RNA polymerase II | 2/1829 | 14/10880 | 0.709083491315895 | 0.952321394920541 | 0.879691410794057 | ICE1/ELL | 2 | FALSE | FALSE |
| robust_down | BP | GO:0045684 | positive regulation of epidermis development | 2/1829 | 14/10880 | 0.709083491315895 | 0.952321394920541 | 0.879691410794057 | PTCH1/NCOA3 | 2 | FALSE | FALSE |
| robust_down | BP | GO:0045725 | positive regulation of glycogen biosynthetic process | 2/1829 | 14/10880 | 0.709083491315895 | 0.952321394920541 | 0.879691410794057 | IRS1/IRS2 | 2 | FALSE | FALSE |
| robust_down | BP | GO:0045761 | regulation of adenylate cyclase activity | 2/1829 | 14/10880 | 0.709083491315895 | 0.952321394920541 | 0.879691410794057 | CAP1/GNAI3 | 2 | FALSE | FALSE |
| robust_down | BP | GO:0046629 | gamma-delta T cell activation | 2/1829 | 14/10880 | 0.709083491315895 | 0.952321394920541 | 0.879691410794057 | EGR3/NCKAP1L | 2 | FALSE | FALSE |
| robust_down | BP | GO:0048535 | lymph node development | 2/1829 | 14/10880 | 0.709083491315895 | 0.952321394920541 | 0.879691410794057 | CD2AP/SPNS2 | 2 | FALSE | FALSE |
| robust_down | BP | GO:0051968 | positive regulation of synaptic transmission, glutamaterg | 2/1829 | 14/10880 | 0.709083491315895 | 0.952321394920541 | 0.879691410794057 | NLGN2/CCL2 | 2 | FALSE | FALSE |
| robust_down | BP | GO:0055012 | ventricular cardiac muscle cell differentiation | 2/1829 | 14/10880 | 0.709083491315895 | 0.952321394920541 | 0.879691410794057 | RARA/MEF2A | 2 | FALSE | FALSE |
| robust_down | BP | GO:0060973 | cell migration involved in heart development | 2/1829 | 14/10880 | 0.709083491315895 | 0.952321394920541 | 0.879691410794057 | PDGFRB/ENG | 2 | FALSE | FALSE |
| robust_down | BP | GO:0061668 | mitochondrial ribosome assembly | 2/1829 | 14/10880 | 0.709083491315895 | 0.952321394920541 | 0.879691410794057 | MTERF3/DHX30 | 2 | FALSE | FALSE |
| robust_down | BP | GO:0072393 | microtubule anchoring at microtubule organizing center | 2/1829 | 14/10880 | 0.709083491315895 | 0.952321394920541 | 0.879691410794057 | CCDC68/PCM1 | 2 | FALSE | FALSE |
| robust_down | BP | GO:0090158 | endoplasmic reticulum membrane organization | 2/1829 | 14/10880 | 0.709083491315895 | 0.952321394920541 | 0.879691410794057 | ATL3/LPCAT3 | 2 | FALSE | FALSE |
| robust_down | BP | GO:0090231 | regulation of spindle checkpoint | 2/1829 | 14/10880 | 0.709083491315895 | 0.952321394920541 | 0.879691410794057 | CDK5RAP2/DUSP1 | 2 | FALSE | FALSE |
| robust_down | BP | GO:0099150 | regulation of postsynaptic specialization assembly | 2/1829 | 14/10880 | 0.709083491315895 | 0.952321394920541 | 0.879691410794057 | PTPRS/CBLN1 | 2 | FALSE | FALSE |
| robust_down | BP | GO:1902307 | positive regulation of sodium ion transmembrane transp | 2/1829 | 14/10880 | 0.709083491315895 | 0.952321394920541 | 0.879691410794057 | WNK3/ACTN4 | 2 | FALSE | FALSE |
| robust_down | BP | GO:1902514 | regulation of calcium ion transmembrane transport via [illegible] | 2/1829 | 14/10880 | 0.709083491315895 | 0.952321394920541 | 0.879691410794057 | G6PD/SESTD1 | 2 | FALSE | FALSE |
| robust_down | BP | GO:1903427 | negative regulation of reactive oxygen species biosynthe | 2/1829 | 14/10880 | 0.709083491315895 | 0.952321394920541 | 0.879691410794057 | ABCB7/RHOA | 2 | FALSE | FALSE |
| robust_down | BP | GO:1905906 | regulation of amyloid fibril formation | 2/1829 | 14/10880 | 0.709083491315895 | 0.952321394920541 | 0.879691410794057 | LDLR/PSEN1 | 2 | FALSE | FALSE |
| robust_down | BP | GO:1990403 | embryonic brain development | 2/1829 | 14/10880 | 0.709083491315895 | 0.952321394920541 | 0.879691410794057 | IFT140/MEGF8 | 2 | FALSE | FALSE |
| robust_down | BP | GO:2001028 | positive regulation of endothelial cell chemotaxis | 2/1829 | 14/10880 | 0.709083491315895 | 0.952321394920541 | 0.879691410794057 | PRKD1/MET | 2 | FALSE | FALSE |
| robust_down | BP | GO:2001251 | negative regulation of chromosome organization | 10/1829 | 67/10880 | 0.709785674095311 | 0.952321394920541 | 0.879691410794057 | ZW10/CDK5RAP2/DUSP1/MAD2L2/HNRNPU/BAZ1B/IK/[illegible] | 10 | FALSE | FALSE |
| robust_down | BP | GO:0006491 | N-glycan processing | 3/1829 | 21/10880 | 0.71059106607209 | 0.952321394920541 | 0.879691410794057 | MAN1A1/MAN2A2/MAN2A1 | 3 | FALSE | FALSE |
| robust_down | BP | GO:0010592 | positive regulation of lamellipodium assembly | 3/1829 | 21/10880 | 0.71059106607209 | 0.952321394920541 | 0.879691410794057 | WASF2/CYFIP1/RAC1 | 3 | FALSE | FALSE |
| robust_down | BP | GO:0030262 | apoptotic nuclear changes | 3/1829 | 21/10880 | 0.71059106607209 | 0.952321394920541 | 0.879691410794057 | CECR2/ENDOG/VPS54 | 3 | FALSE | FALSE |
| robust_down | BP | GO:0030517 | negative regulation of axon extension | 3/1829 | 21/10880 | 0.71059106607209 | 0.952321394920541 | 0.879691410794057 | PTPRS/ARHGAP4/NTN1 | 3 | FALSE | FALSE |
| robust_down | BP | GO:0031167 | rRNA methylation | 3/1829 | 21/10880 | 0.71059106607209 | 0.952321394920541 | 0.879691410794057 | TRMT2B/FBL/FTSJ3 | 3 | FALSE | FALSE |
| robust_down | BP | GO:0033622 | integrin activation | 3/1829 | 21/10880 | 0.71059106607209 | 0.952321394920541 | 0.879691410794057 | FBLIM1/FARP2/RAP1B | 3 | FALSE | FALSE |
| robust_down | BP | GO:0034138 | toll-like receptor 3 signaling pathway | 3/1829 | 21/10880 | 0.71059106607209 | 0.952321394920541 | 0.879691410794057 | TNIP2/RFTN1/TICAM1 | 3 | FALSE | FALSE |
| robust_down | BP | GO:0034453 | microtubule anchoring | 3/1829 | 21/10880 | 0.71059106607209 | 0.952321394920541 | 0.879691410794057 | CCDC68/PCM1/CEP350 | 3 | FALSE | FALSE |
| robust_down | BP | GO:0035493 | SNARE complex assembly | 3/1829 | 21/10880 | 0.71059106607209 | 0.952321394920541 | 0.879691410794057 | ANKRD27/TGFBRAP1/VAMP8 | 3 | FALSE | FALSE |
| robust_down | BP | GO:0042790 | nucleolar large rRNA transcription by RNA polymerase I | 3/1829 | 21/10880 | 0.71059106607209 | 0.952321394920541 | 0.879691410794057 | TAF1B/DEDD/POLR1D | 3 | FALSE | FALSE |
| robust_down | BP | GO:0044804 | nucleophagy | 3/1829 | 21/10880 | 0.71059106607209 | 0.952321394920541 | 0.879691410794057 | SNX30/ULK1/ATG2B | 3 | FALSE | FALSE |
| robust_down | BP | GO:0045980 | negative regulation of nucleotide metabolic process | 3/1829 | 21/10880 | 0.71059106607209 | 0.952321394920541 | 0.879691410794057 | PID1/NUPR1/GIT1 | 3 | FALSE | FALSE |
| robust_down | BP | GO:0046856 | phosphatidylinositol dephosphorylation | 3/1829 | 21/10880 | 0.71059106607209 | 0.952321394920541 | 0.879691410794057 | INPP5K/MTMR3/OCRL | 3 | FALSE | FALSE |
| robust_down | BP | GO:0046949 | fatty-acyl-CoA biosynthetic process | 3/1829 | 21/10880 | 0.71059106607209 | 0.952321394920541 | 0.879691410794057 | ACSL1/FASN/ACACA | 3 | FALSE | FALSE |
| robust_down | BP | GO:0050432 | catecholamine secretion | 3/1829 | 21/10880 | 0.71059106607209 | 0.952321394920541 | 0.879691410794057 | MECP2/ADRA2B/KCNB1 | 3 | FALSE | FALSE |
| robust_down | BP | GO:0050686 | negative regulation of mRNA processing | 3/1829 | 21/10880 | 0.71059106607209 | 0.952321394920541 | 0.879691410794057 | PTBP1/NPM1/HNRNPK | 3 | FALSE | FALSE |
| robust_down | BP | GO:0050820 | positive regulation of coagulation | 3/1829 | 21/10880 | 0.71059106607209 | 0.952321394920541 | 0.879691410794057 | THBD/PSEN1/CD36 | 3 | FALSE | FALSE |
| robust_down | BP | GO:0071875 | adrenergic receptor signaling pathway | 3/1829 | 21/10880 | 0.71059106607209 | 0.952321394920541 | 0.879691410794057 | ADRA2B/GSK3A/ADCY9 | 3 | FALSE | FALSE |
| robust_down | BP | GO:1900543 | negative regulation of purine nucleotide metabolic proc | 3/1829 | 21/10880 | 0.71059106607209 | 0.952321394920541 | 0.879691410794057 | PID1/NUPR1/GIT1 | 3 | FALSE | FALSE |
| robust_down | BP | GO:1901028 | regulation of mitochondrial outer membrane permeabili | 3/1829 | 21/10880 | 0.71059106607209 | 0.952321394920541 | 0.879691410794057 | SLC25A4/GSK3A/ACAA2 | 3 | FALSE | FALSE |
| robust_down | BP | GO:1901673 | regulation of mitotic spindle assembly | 3/1829 | 21/10880 | 0.71059106607209 | 0.952321394920541 | 0.879691410794057 | HNRNPU/CHMP3/RCC1 | 3 | FALSE | FALSE |
| robust_down | BP | GO:1902018 | negative regulation of cilium assembly | 3/1829 | 21/10880 | 0.71059106607209 | 0.952321394920541 | 0.879691410794057 | LPAR1/GDI2/TESK1 | 3 | FALSE | FALSE |
| robust_down | BP | GO:1902914 | regulation of protein polyubiquitination | 3/1829 | 21/10880 | 0.71059106607209 | 0.952321394920541 | 0.879691410794057 | SASH1/BIRC2/PPIA | 3 | FALSE | FALSE |
| robust_down | BP | GO:1904706 | negative regulation of vascular associated smooth muscl | 3/1829 | 21/10880 | 0.71059106607209 | 0.952321394920541 | 0.879691410794057 | NDRG2/PPARG/GNA12 | 3 | FALSE | FALSE |

| set | ONTOLOGY | ID | Description | GeneRatio | BgRatio | pvalue | p.adjust | qvalue | geneID | Count | contains_NPPA | contains_NPPB |
|---|---|---|---|---|---|---|---|---|---|---|---|---|
| robust_down | BP | GO:2000786 | positive regulation of autophagosome assembly | 3/1829 | 21/10880 | 0.71059106607209 | 0.952321394920541 | 0.879691410794057 | SNX30/PIP4K2C/ULK1 | 3 | FALSE | FALSE |
| robust_down | BP | GO:0007098 | centrosome cycle | 18/1829 | 118/10880 | 0.712238574746877 | 0.953785180787593 | 0.88104355919832 | CNTLN/CDK5RAP2/NPM1/CEP250/CEP152/SIRT1/CDK2 | 18 | FALSE | FALSE |
| robust_down | BP | GO:0032434 | regulation of proteasomal ubiquitin-dependent protein c | 18/1829 | 118/10880 | 0.712238574746877 | 0.953785180787593 | 0.88104355919832 | RACK1/KEAP1/DVL1/UBXN1/BAG6/ZER1/SIRT1/CDK2/BE | 18 | FALSE | FALSE |
| robust_down | BP | GO:0050905 | neuromuscular process | 18/1829 | 118/10880 | 0.712238574746877 | 0.953785180787593 | 0.88104355919832 | NLGN2/MYO7A/DVL1/MECP2/NPR2/CLN8/ADGRD1/TPP | 18 | FALSE | FALSE |
| robust_down | BP | GO:0032200 | telomere organization | 21/1829 | 137/10880 | 0.713944893030286 | 0.955633455281876 | 0.882750872723022 | KLF4/WRN/TNKS1BP1/HNRNPA2B1/RIF1/DOT1L/CDK2/ | 21 | FALSE | FALSE |
| robust_down | BP | GO:0003382 | epithelial cell morphogenesis | 4/1829 | 28/10880 | 0.716400550699377 | 0.955633455281876 | 0.882750872723022 | ID1/RAC1/FLNB/MET | 4 | FALSE | FALSE |
| robust_down | BP | GO:0006505 | GPI anchor metabolic process | 4/1829 | 28/10880 | 0.716400550699377 | 0.955633455281876 | 0.882750872723022 | PIGH/PIGW/PIGC/PIGA | 4 | FALSE | FALSE |
| robust_down | BP | GO:0006506 | GPI anchor biosynthetic process | 4/1829 | 28/10880 | 0.716400550699377 | 0.955633455281876 | 0.882750872723022 | PIGH/PIGW/PIGC/PIGA | 4 | FALSE | FALSE |
| robust_down | BP | GO:0030947 | regulation of vascular endothelial growth factor recepto | 4/1829 | 28/10880 | 0.716400550699377 | 0.955633455281876 | 0.882750872723022 | MMRN2/MMRN1/HGS/ITGA5 | 4 | FALSE | FALSE |
| robust_down | BP | GO:0033574 | response to testosterone | 4/1829 | 28/10880 | 0.716400550699377 | 0.955633455281876 | 0.882750872723022 | DUSP1/RWDD1/SIRT1/ELK1 | 4 | FALSE | FALSE |
| robust_down | BP | GO:0042596 | fear response | 4/1829 | 28/10880 | 0.716400550699377 | 0.955633455281876 | 0.882750872723022 | SLC1A1/MECP2/DPP4/LARGE1 | 4 | FALSE | FALSE |
| robust_down | BP | GO:0043247 | telomere maintenance in response to DNA damage | 4/1829 | 28/10880 | 0.716400550699377 | 0.955633455281876 | 0.882750872723022 | RIF1/CDK2/MAD2L2/INO80 | 4 | FALSE | FALSE |
| robust_down | BP | GO:0045738 | negative regulation of DNA repair | 4/1829 | 28/10880 | 0.716400550699377 | 0.955633455281876 | 0.882750872723022 | RIF1/RNF169/MAD2L2/TP53BP1 | 4 | FALSE | FALSE |
| robust_down | BP | GO:0050931 | pigment cell differentiation | 4/1829 | 28/10880 | 0.716400550699377 | 0.955633455281876 | 0.882750872723022 | ANKRD27/GNA11/RAB32/CD63 | 4 | FALSE | FALSE |
| robust_down | BP | GO:0140058 | neuron projection arborization | 4/1829 | 28/10880 | 0.716400550699377 | 0.955633455281876 | 0.882750872723022 | SSNA1/DVL1/TPBG/VPS13A | 4 | FALSE | FALSE |
| robust_down | BP | GO:0180046 | GPI anchored protein biosynthesis | 4/1829 | 28/10880 | 0.716400550699377 | 0.955633455281876 | 0.882750872723022 | PIGH/PIGW/PIGC/PIGA | 4 | FALSE | FALSE |
| robust_down | BP | GO:1904894 | positive regulation of receptor signaling pathway via ST | 4/1829 | 28/10880 | 0.716400550699377 | 0.955633455281876 | 0.882750872723022 | HES1/EP300/USP1/OCIAD2 | 4 | FALSE | FALSE |
| robust_down | BP | GO:2000378 | negative regulation of reactive oxygen species metabolic | 4/1829 | 28/10880 | 0.716400550699377 | 0.955633455281876 | 0.882750872723022 | ABCB7/G6PD/BCR/RHOA | 4 | FALSE | FALSE |
| robust_down | BP | GO:2000406 | positive regulation of T cell migration | 4/1829 | 28/10880 | 0.716400550699377 | 0.955633455281876 | 0.882750872723022 | ABL2/SELENOK/RHOA/ADAM17 | 4 | FALSE | FALSE |
| robust_down | BP | GO:0009132 | nucleoside diphosphate metabolic process | 17/1829 | 112/10880 | 0.71660072465077 | 0.955653088541776 | 0.882769008627761 | NUPR1/EP300/ENO1/CASK/FOXK2/CMPK1/PSEN1/FOXK | 17 | FALSE | FALSE |
| robust_down | BP | GO:0006397 | mRNA processing | 69/1829 | 434/10880 | 0.717394923341536 | 0.956464693396879 | 0.883518715421918 | CWF19L2/ILF3/CDK13/SSU72/PTBP1/PRPF8/PUF60/T | 69 | FALSE | FALSE |
| robust_down | BP | GO:0098661 | inorganic anion transmembrane transport | 9/1829 | 61/10880 | 0.718099110775262 | 0.957155902179236 | 0.884157208300633 | CLCN7/SLC5A6/SLC1A1/LRRC8A/SLC4A2/SLC12A7/CLCC1 | 9 | FALSE | FALSE |
| robust_down | BP | GO:0046470 | phosphatidylcholine metabolic process | 7/1829 | 48/10880 | 0.718521111616795 | 0.957223187218548 | 0.884219361762136 | GPAT4/MECP2/LDLR/LPCAT2/PLA2G2A/LPCAT3/PLA2G5 | 7 | FALSE | FALSE |
| robust_down | BP | GO:0046902 | regulation of mitochondrial membrane permeability | 7/1829 | 48/10880 | 0.718521111616795 | 0.957223187218548 | 0.884219361762136 | SLC25A4/BNIP3L/GSK3A/RHOT1/ACAA2/BNIP3/VDAC2 | 7 | FALSE | FALSE |
| robust_down | BP | GO:0072522 | purine-containing compound biosynthetic process | 31/1829 | 200/10880 | 0.719813302232939 | 0.958696807031878 | 0.885580594114446 | PID1/COASY/ACACB/ADA/ACSL1/ENO1/ACSS1/MT-ND1 | 31 | FALSE | FALSE |
| robust_down | BP | GO:0007215 | glutamate receptor signaling pathway | 5/1829 | 35/10880 | 0.723625884051343 | 0.96253076420149 | 0.889122149737841 | GNAQ/SLC1A1/FMR1/CCL2/KCNB1 | 5 | FALSE | FALSE |
| robust_down | BP | GO:0030201 | heparan sulfate proteoglycan metabolic process | 5/1829 | 35/10880 | 0.723625884051343 | 0.96253076420149 | 0.889122149737841 | HS6ST1/HS3ST3B1/NAGLU/DSE/TM9SF2 | 5 | FALSE | FALSE |
| robust_down | BP | GO:0045620 | negative regulation of lymphocyte differentiation | 5/1829 | 35/10880 | 0.723625884051343 | 0.96253076420149 | 0.889122149737841 | ANXA1/ZC3H12A/SLC4A2/BCL6/ZBTB7B | 5 | FALSE | FALSE |
| robust_down | BP | GO:0071027 | nuclear RNA surveillance | 5/1829 | 35/10880 | 0.723625884051343 | 0.96253076420149 | 0.889122149737841 | INTS1/INTS6/EXOSC6/INTS12/INTS8 | 5 | FALSE | FALSE |
| robust_down | BP | GO:1904427 | positive regulation of calcium ion transmembrane transp | 5/1829 | 35/10880 | 0.723625884051343 | 0.96253076420149 | 0.889122149737841 | PPP3CA/PDPK1/F2RL3/G6PD/HTT | 5 | FALSE | FALSE |
| robust_down | BP | GO:0009117 | nucleotide metabolic process | 61/1829 | 386/10880 | 0.725472724944208 | 0.964738310100001 | 0.891161334383079 | PID1/NUPR1/DPYD/EP300/ACACB/ADA/RFK/ENO1/MT- | 61 | FALSE | FALSE |
| robust_down | BP | GO:0001819 | positive regulation of cytokine production | 48/1829 | 306/10880 | 0.725990303073076 | 0.965177510767688 | 0.891567038861672 | RELA/MALT1/C3/AKAP12/ATF4/RIPK1/UAP1/RARA/ANX | 48 | FALSE | FALSE |
| robust_down | BP | GO:0007093 | mitotic cell cycle checkpoint signaling | 15/1829 | 100/10880 | 0.726472174471391 | 0.965233724195396 | 0.891618965101899 | ZW10/RBBP8/FOXO4/CDK5RAP2/DUSP1/FOXN3/CDK2/F | 15 | FALSE | FALSE |
| robust_down | BP | GO:0006486 | protein glycosylation | 21/1829 | 138/10880 | 0.726599259988957 | 0.965233724195396 | 0.891618965101899 | MGAT1/ALG12/TMTC2/MAN1A1/GALNT15/B3GNT7/ST6 | 21 | FALSE | FALSE |
| robust_down | BP | GO:0043413 | macromolecule glycosylation | 21/1829 | 138/10880 | 0.726599259988957 | 0.965233724195396 | 0.891618965101899 | MGAT1/ALG12/TMTC2/MAN1A1/GALNT15/B3GNT7/ST6 | 21 | FALSE | FALSE |
| robust_down | BP | GO:0006163 | purine nucleotide metabolic process | 53/1829 | 337/10880 | 0.727302917688232 | 0.965233724195396 | 0.891618965101899 | PID1/NUPR1/EP300/ACACB/ADA/ENO1/MT-ND1/NUDT4 | 53 | FALSE | FALSE |
| robust_down | BP | GO:0043242 | negative regulation of protein-containing complex disas | 10/1829 | 68/10880 | 0.72763895854448 | 0.965233724195396 | 0.891618965101899 | GSN/EPS8/TMOD3/TMEM39A/TMOD1/PHF23/SPTBN1/T | 10 | FALSE | FALSE |
| robust_down | BP | GO:1903051 | negative regulation of proteolysis involved in protein ca | 10/1829 | 68/10880 | 0.72763895854448 | 0.965233724195396 | 0.891618965101899 | UBXN1/RPL5/BAG6/USP25/PSEN1/UBXN2A/SENP1/TLK2 | 10 | FALSE | FALSE |
| robust_down | BP | GO:0000959 | mitochondrial RNA metabolic process | 8/1829 | 55/10880 | 0.727718420046402 | 0.965233724195396 | 0.891618965101899 | KANSL1/MTO1/SLC25A33/FOXO3/TWNK/METTL4/MTER | 8 | FALSE | FALSE |
| robust_down | BP | GO:0006278 | RNA-templated DNA biosynthetic process | 8/1829 | 55/10880 | 0.727718420046402 | 0.965233724195396 | 0.891618965101899 | TNKS1BP1/XRCC5/TCP1/HNRNPU/RFC1/RAD50/CCT7/TN | 8 | FALSE | FALSE |
| robust_down | BP | GO:1990849 | vacuolar localization | 8/1829 | 55/10880 | 0.727718420046402 | 0.965233724195396 | 0.891618965101899 | GATA2/SYTL4/PDPK1/VAMP8/APOLD1/KLC2/NDEL1/SPA | 8 | FALSE | FALSE |
| robust_down | BP | GO:0006310 | DNA recombination | 36/1829 | 232/10880 | 0.728899098845142 | 0.966550966636391 | 0.892835746398064 | STAT6/KDM1A/WRN/CREBBP/RBBP8/MSH6/NFKBIZ/EPC | 36 | FALSE | FALSE |
| robust_down | BP | GO:0030177 | positive regulation of Wnt signaling pathway | 17/1829 | 113/10880 | 0.730449392481287 | 0.968230388435038 | 0.894387084989478 | EGFR/SKI/JUP/LGR4/EDA/BMP2/DAAM2/SMAD3/RNF22 | 17 | FALSE | FALSE |
| robust_down | BP | GO:0072521 | purine-containing compound metabolic process | 70/1829 | 442/10880 | 0.730905206194647 | 0.968230388435038 | 0.894387084989478 | PID1/ACSM3/NUPR1/KDM1A/DPYD/COASY/HSD17B4/EI | 70 | FALSE | FALSE |
| robust_down | BP | GO:0019229 | regulation of vasoconstriction | 6/1829 | 42/10880 | 0.731292969491397 | 0.968230388435038 | 0.894387084989478 | MMP2/AGTR1/ADRA2B/ECE1/RHOA/CD38 | 6 | FALSE | FALSE |
| robust_down | BP | GO:0046365 | monosaccharide catabolic process | 6/1829 | 42/10880 | 0.731292969491397 | 0.968230388435038 | 0.894387084989478 | ENO1/FUT1/FOXK2/FOXK1/NUDT5/GALK1 | 6 | FALSE | FALSE |
| robust_down | BP | GO:0060976 | coronary vasculature development | 6/1829 | 42/10880 | 0.731292969491397 | 0.968230388435038 | 0.894387084989478 | PDGFRB/TGFBR3/KCNJ8/TGFBR1/SNX17/MEGF8 | 6 | FALSE | FALSE |
| robust_down | BP | GO:1900181 | negative regulation of protein localization to nucleus | 6/1829 | 42/10880 | 0.731292969491397 | 0.968230388435038 | 0.894387084989478 | MCOLN1/APOD/YWHAZ/MARK3/NFKBIA/CD36 | 6 | FALSE | FALSE |
| robust_down | BP | GO:0072524 | pyridine-containing compound metabolic process | 23/1829 | 151/10880 | 0.731546634648743 | 0.968317443705361 | 0.894467500880559 | NUPR1/EP300/ACACB/ENO1/SLC25A13/FMO2/PRPS2/FO | 23 | FALSE | FALSE |
| robust_down | BP | GO:0022613 | ribonucleoprotein complex biogenesis | 67/1829 | 424/10880 | 0.733894494072229 | 0.97117573907401 | 0.897107804772422 | RPS5/GTF3A/PRPF8/DHX37/PUF60/EIF3B/NPM1/TBL3/ | 67 | FALSE | FALSE |
| robust_down | BP | GO:0002181 | cytoplasmic translation | 29/1829 | 189/10880 | 0.735484183729724 | 0.972722500996159 | 0.898536600958998 | ZNF385A/RACK1/RPS2/ALKBH3/RPS5/RPL3/EIF2B5/EIF | 29 | FALSE | FALSE |
| robust_down | BP | GO:0008333 | endosome to lysosome transport | 9/1829 | 62/10880 | 0.736452853265533 | 0.972722500996159 | 0.898536600958998 | SNX16/TGFBRAP1/UEVLD/LYST/DENND3/AKTIP/CHMP3 | 9 | FALSE | FALSE |
| robust_down | BP | GO:0010833 | telomere maintenance via telomere lengthening | 9/1829 | 62/10880 | 0.736452853265533 | 0.972722500996159 | 0.898536600958998 | TNKS1BP1/HNRNPA2B1/XRCC5/TCP1/HNRNPU/RFC1/RA | 9 | FALSE | FALSE |
| robust_down | BP | GO:0045913 | positive regulation of carbohydrate metabolic process | 9/1829 | 62/10880 | 0.736452853265533 | 0.972722500996159 | 0.898536600958998 | IRS1/PTH1R/IRS2/FOXO1/SIRT1/PSEN1/PPP4R3B/PDGFB | 9 | FALSE | FALSE |
| robust_down | BP | GO:0043525 | positive regulation of neuron apoptotic process | 7/1829 | 49/10880 | 0.739008040789285 | 0.972722500996159 | 0.898536600958998 | MMP2/NUPR1/ATF4/RIPK1/NFATC4/GSK3A/FOXO3 | 7 | FALSE | FALSE |
| robust_down | BP | GO:0070918 | regulatory ncRNA processing | 7/1829 | 49/10880 | 0.739008040789285 | 0.972722500996159 | 0.898536600958998 | RIPK1/HNRNPA2B1/ZC3H7B/SMAD3/PRKRA/DDX5/TDRD | 7 | FALSE | FALSE |
| robust_down | BP | GO:0001573 | ganglioside metabolic process | 3/1829 | 22/10880 | 0.740829753268547 | 0.972722500996159 | 0.898536600958998 | ST6GALNAC3/NAGLU/NEU1 | 3 | FALSE | FALSE |
| robust_down | BP | GO:0006085 | acetyl-CoA biosynthetic process | 3/1829 | 22/10880 | 0.740829753268547 | 0.972722500996159 | 0.898536600958998 | ACSS1/TPK1/MLYCD | 3 | FALSE | FALSE |
| robust_down | BP | GO:0009219 | pyrimidine deoxyribonucleotide metabolic process | 3/1829 | 22/10880 | 0.740829753268547 | 0.972722500996159 | 0.898536600958998 | DPYD/SHMT1/MBD4 | 3 | FALSE | FALSE |
| robust_down | BP | GO:0016266 | protein O-linked glycosylation via N-acetyl-galactosamin | 3/1829 | 22/10880 | 0.740829753268547 | 0.972722500996159 | 0.898536600958998 | GALNT15/B3GNT7/GXYLT1 | 3 | FALSE | FALSE |
| robust_down | BP | GO:0032196 | transposition | 3/1829 | 22/10880 | 0.740829753268547 | 0.972722500996159 | 0.898536600958998 | ZFP92/UBR2/TDRD9 | 3 | FALSE | FALSE |
| robust_down | BP | GO:0045777 | positive regulation of blood pressure | 3/1829 | 22/10880 | 0.740829753268547 | 0.972722500996159 | 0.898536600958998 | ENG/ADRA2B/RHOA | 3 | FALSE | FALSE |

| set | ONTOLOGY | ID | Description | GeneRatio | BgRatio | pvalue | p.adjust | qvalue | geneID | Count | contains_NPPA | contains_NPPB |
|---|---|---|---|---|---|---|---|---|---|---|---|---|
| robust_down | BP | GO:0050860 | negative regulation of T cell receptor signaling pathway | 3/1829 | 22/10880 | 0.740829753268547 | 0.972722500996159 | 0.898536600958998 | EZR/CBLB/NCK1 | 3 | FALSE | FALSE |
| robust_down | BP | GO:0051560 | mitochondrial calcium ion homeostasis | 3/1829 | 22/10880 | 0.740829753268547 | 0.972722500996159 | 0.898536600958998 | RAP1GDS1/C19orf12/BNIP3 | 3 | FALSE | FALSE |
| robust_down | BP | GO:0051882 | mitochondrial depolarization | 3/1829 | 22/10880 | 0.740829753268547 | 0.972722500996159 | 0.898536600958998 | DCN/RACK1/GOT1 | 3 | FALSE | FALSE |
| robust_down | BP | GO:0055075 | potassium ion homeostasis | 3/1829 | 22/10880 | 0.740829753268547 | 0.972722500996159 | 0.898536600958998 | SLC12A7/YWHAE/ATP1A1 | 3 | FALSE | FALSE |
| robust_down | BP | GO:0090162 | establishment of epithelial cell polarity | 3/1829 | 22/10880 | 0.740829753268547 | 0.972722500996159 | 0.898536600958998 | HES1/PARD3/RHOA | 3 | FALSE | FALSE |
| robust_down | BP | GO:1903599 | positive regulation of autophagy of mitochondrion | 3/1829 | 22/10880 | 0.740829753268547 | 0.972722500996159 | 0.898536600958998 | SLC25A4/BNIP3/HTT | 3 | FALSE | FALSE |
| robust_down | BP | GO:1903902 | positive regulation of viral life cycle | 3/1829 | 22/10880 | 0.740829753268547 | 0.972722500996159 | 0.898536600958998 | AXL/FURIN/FMR1 | 3 | FALSE | FALSE |
| robust_down | BP | GO:1905144 | response to acetylcholine | 3/1829 | 22/10880 | 0.740829753268547 | 0.972722500996159 | 0.898536600958998 | GNAQ/GNA11/LARGE1 | 3 | FALSE | FALSE |
| robust_down | BP | GO:0003230 | cardiac atrium development | 4/1829 | 29/10880 | 0.74268880386273 | 0.972722500996159 | 0.898536600958998 | BMP2/MYH6/ENG/SOS1 | 4 | FALSE | FALSE |
| robust_down | BP | GO:0021545 | cranial nerve development | 4/1829 | 29/10880 | 0.74268880386273 | 0.972722500996159 | 0.898536600958998 | HES1/LPAR1/MAFB/NPR2 | 4 | FALSE | FALSE |
| robust_down | BP | GO:0031018 | endocrine pancreas development | 4/1829 | 29/10880 | 0.74268880386273 | 0.972722500996159 | 0.898536600958998 | HES1/RHEB/PDPK1/GSK3A | 4 | FALSE | FALSE |
| robust_down | BP | GO:0033260 | nuclear DNA replication | 4/1829 | 29/10880 | 0.74268880386273 | 0.972722500996159 | 0.898536600958998 | WRN/POLA1/BCL6/INO80 | 4 | FALSE | FALSE |
| robust_down | BP | GO:0051155 | positive regulation of striated muscle cell differentiation | 4/1829 | 29/10880 | 0.74268880386273 | 0.972722500996159 | 0.898536600958998 | MAML1/MMP14/ARRB2/PRKD1 | 4 | FALSE | FALSE |
| robust_down | BP | GO:0002753 | cytoplasmic pattern recognition receptor signaling path | 26/1829 | 171/10880 | 0.74429393719704 | 0.972722500996159 | 0.898536600958998 | PEPD/RELA/PTPRS/BIRC2/GPATCH3/UFD1/TNIP2/BIRC | 26 | FALSE | FALSE |
| robust_down | BP | GO:0043648 | dicarboxylic acid metabolic process | 10/1829 | 69/10880 | 0.744753827647068 | 0.972722500996159 | 0.898536600958998 | ATIC/GLUL/PCK2/SHMT1/GLUD1/GOT1/SLC25A32/MTH | 10 | FALSE | FALSE |
| robust_down | BP | GO:0002698 | negative regulation of immune effector process | 12/1829 | 82/10880 | 0.745081226759165 | 0.972722500996159 | 0.898536600958998 | SERPING1/AXL/ANXA1/CD55/ZC3H12A/ARRB2/SERPINB[illegible] | 12 | FALSE | FALSE |
| robust_down | BP | GO:0002098 | tRNA wobble uridine modification | 2/1829 | 15/10880 | 0.745256827854228 | 0.972722500996159 | 0.898536600958998 | KTI12/MTO1 | 2 | FALSE | FALSE |
| robust_down | BP | GO:0002223 | stimulatory C-type lectin receptor signaling pathway | 2/1829 | 15/10880 | 0.745256827854228 | 0.972722500996159 | 0.898536600958998 | CREBBP/EP300 | 2 | FALSE | FALSE |
| robust_down | BP | GO:0002719 | negative regulation of cytokine production involved in | 2/1829 | 15/10880 | 0.745256827854228 | 0.972722500996159 | 0.898536600958998 | AXL/BCL6 | 2 | FALSE | FALSE |
| robust_down | BP | GO:0007063 | regulation of sister chromatid cohesion | 2/1829 | 15/10880 | 0.745256827854228 | 0.972722500996159 | 0.898536600958998 | NSMCE2/CTCF | 2 | FALSE | FALSE |
| robust_down | BP | GO:0007413 | axonal fasciculation | 2/1829 | 15/10880 | 0.745256827854228 | 0.972722500996159 | 0.898536600958998 | TNFRSF21/MEGF8 | 2 | FALSE | FALSE |
| robust_down | BP | GO:0008209 | androgen metabolic process | 2/1829 | 15/10880 | 0.745256827854228 | 0.972722500996159 | 0.898536600958998 | HSD17B4/HSD17B11 | 2 | FALSE | FALSE |
| robust_down | BP | GO:0009125 | nucleoside monophosphate catabolic process | 2/1829 | 15/10880 | 0.745256827854228 | 0.972722500996159 | 0.898536600958998 | DPYD/ADA | 2 | FALSE | FALSE |
| robust_down | BP | GO:0010560 | positive regulation of glycoprotein biosynthetic process | 2/1829 | 15/10880 | 0.745256827854228 | 0.972722500996159 | 0.898536600958998 | SOAT1/RAMP1 | 2 | FALSE | FALSE |
| robust_down | BP | GO:0010955 | negative regulation of protein processing | 2/1829 | 15/10880 | 0.745256827854228 | 0.972722500996159 | 0.898536600958998 | GAS1/FURIN | 2 | FALSE | FALSE |
| robust_down | BP | GO:0010996 | response to auditory stimulus | 2/1829 | 15/10880 | 0.745256827854228 | 0.972722500996159 | 0.898536600958998 | ABHD12/HTT | 2 | FALSE | FALSE |
| robust_down | BP | GO:0014819 | regulation of skeletal muscle contraction | 2/1829 | 15/10880 | 0.745256827854228 | 0.972722500996159 | 0.898536600958998 | ADGRD1/PRKD1 | 2 | FALSE | FALSE |
| robust_down | BP | GO:0017121 | plasma membrane phospholipid scrambling | 2/1829 | 15/10880 | 0.745256827854228 | 0.972722500996159 | 0.898536600958998 | TMEM63B/VDAC2 | 2 | FALSE | FALSE |
| robust_down | BP | GO:0032897 | negative regulation of viral transcription | 2/1829 | 15/10880 | 0.745256827854228 | 0.972722500996159 | 0.898536600958998 | ZFP36/HEXIM1 | 2 | FALSE | FALSE |
| robust_down | BP | GO:0034058 | endosomal vesicle fusion | 2/1829 | 15/10880 | 0.745256827854228 | 0.972722500996159 | 0.898536600958998 | TGFBRAP1/ANKFY1 | 2 | FALSE | FALSE |
| robust_down | BP | GO:0042219 | modified amino acid catabolic process | 2/1829 | 15/10880 | 0.745256827854228 | 0.972722500996159 | 0.898536600958998 | GGT5/ABHD12 | 2 | FALSE | FALSE |
| robust_down | BP | GO:0044819 | mitotic G1/S transition checkpoint signaling | 2/1829 | 15/10880 | 0.745256827854228 | 0.972722500996159 | 0.898536600958998 | CDK2/RFWD3 | 2 | FALSE | FALSE |
| robust_down | BP | GO:0045655 | regulation of monocyte differentiation | 2/1829 | 15/10880 | 0.745256827854228 | 0.972722500996159 | 0.898536600958998 | CTNNBIP1/CSF1 | 2 | FALSE | FALSE |
| robust_down | BP | GO:0045907 | positive regulation of vasoconstriction | 2/1829 | 15/10880 | 0.745256827854228 | 0.972722500996159 | 0.898536600958998 | RHOA/CD38 | 2 | FALSE | FALSE |
| robust_down | BP | GO:0048339 | paraxial mesoderm development | 2/1829 | 15/10880 | 0.745256827854228 | 0.972722500996159 | 0.898536600958998 | SMAD3/TEAD2 | 2 | FALSE | FALSE |
| robust_down | BP | GO:0051014 | actin filament severing | 2/1829 | 15/10880 | 0.745256827854228 | 0.972722500996159 | 0.898536600958998 | GSN/FLII | 2 | FALSE | FALSE |
| robust_down | BP | GO:0060841 | venous blood vessel development | 2/1829 | 15/10880 | 0.745256827854228 | 0.972722500996159 | 0.898536600958998 | ACVRL1/ENG | 2 | FALSE | FALSE |
| robust_down | BP | GO:0098761 | cellular response to interleukin-7 | 2/1829 | 15/10880 | 0.745256827854228 | 0.972722500996159 | 0.898536600958998 | ATIC/PDIA3 | 2 | FALSE | FALSE |
| robust_down | BP | GO:0098915 | membrane repolarization during ventricular cardiac mus | 2/1829 | 15/10880 | 0.745256827854228 | 0.972722500996159 | 0.898536600958998 | KCNJ8/KCND3 | 2 | FALSE | FALSE |
| robust_down | BP | GO:0106030 | neuron projection fasciculation | 2/1829 | 15/10880 | 0.745256827854228 | 0.972722500996159 | 0.898536600958998 | TNFRSF21/MEGF8 | 2 | FALSE | FALSE |
| robust_down | BP | GO:1990840 | response to lectin | 2/1829 | 15/10880 | 0.745256827854228 | 0.972722500996159 | 0.898536600958998 | CREBBP/EP300 | 2 | FALSE | FALSE |
| robust_down | BP | GO:1990858 | cellular response to lectin | 2/1829 | 15/10880 | 0.745256827854228 | 0.972722500996159 | 0.898536600958998 | CREBBP/EP300 | 2 | FALSE | FALSE |
| robust_down | BP | GO:0008306 | associative learning | 8/1829 | 56/10880 | 0.746596905266232 | 0.973324526999301 | 0.899092712694872 | CLSTN2/PDE1B/FOS/SLC1A1/TPBG/MECP2/CLN8/NPTX2 | 8 | FALSE | FALSE |
| robust_down | BP | GO:0033674 | positive regulation of kinase activity | 14/1829 | 95/10880 | 0.746671638805638 | 0.973324526999301 | 0.899092712694872 | SASH1/PDGFRB/SIRT1/XRCC5/MAP3K4/PTK2/TAB2/PDG | 14 | FALSE | FALSE |
| robust_down | BP | GO:0010970 | transport along microtubule | 22/1829 | 146/10880 | 0.746930874185495 | 0.973324526999301 | 0.899092712694872 | ARHGAP21/WDR19/SSNA1/TMEM201/SYBU/AP3S2/IFT[illegible] | 22 | FALSE | FALSE |
| robust_down | BP | GO:0009303 | rRNA transcription | 5/1829 | 36/10880 | 0.74704026863618 | 0.973324526999301 | 0.899092712694872 | GTF3A/GTF3C2/TAF1B/DEDD/POLR1D | 5 | FALSE | FALSE |
| robust_down | BP | GO:0045197 | establishment or maintenance of epithelial cell apical/ba | 5/1829 | 36/10880 | 0.74704026863618 | 0.973324526999301 | 0.899092712694872 | MARK2/DLG3/PARD3/DLG5/RHOA | 5 | FALSE | FALSE |
| robust_down | BP | GO:0120033 | negative regulation of plasma membrane bounded cell p | 5/1829 | 36/10880 | 0.74704026863618 | 0.973324526999301 | 0.899092712694872 | LPAR1/PRKCD/ARHGAP44/GDI2/TESK1 | 5 | FALSE | FALSE |
| robust_down | BP | GO:0140894 | endolysosomal toll-like receptor signaling pathway | 5/1829 | 36/10880 | 0.74704026863618 | 0.973324526999301 | 0.899092712694872 | PTPRS/TNIP2/RFTN1/IRAK1/TICAM1 | 5 | FALSE | FALSE |
| robust_down | BP | GO:0030902 | hindbrain development | 16/1829 | 108/10880 | 0.749035338975985 | 0.975430654976814 | 0.901038214183899 | GATA2/HES1/PTPRS/LPAR1/ATIC/MAFB/NCOA1/MECP2 | 16 | FALSE | FALSE |
| robust_down | BP | GO:0050770 | regulation of axonogenesis | 16/1829 | 108/10880 | 0.749035338975985 | 0.975430654976814 | 0.901038214183899 | UST/PLXNB1/PTPRS/SHTN1/RGMA/ULK1/MARK2/IST1/ | 16 | FALSE | FALSE |
| robust_down | BP | GO:0006986 | response to unfolded protein | 21/1829 | 140/10880 | 0.750864470992663 | 0.977318671135437 | 0.902782238425127 | RACK1/TOR1B/PARP6/ATF4/FUT1/SIRT1/EDEM2/CREBR | 21 | FALSE | FALSE |
| robust_down | BP | GO:0060759 | regulation of response to cytokine stimulus | 21/1829 | 140/10880 | 0.750864470992663 | 0.977318671135437 | 0.902782238425127 | KLF4/AXL/RIPK1/CSF1/ULK1/CREBRF/SPATA2/USP25/ | 21 | FALSE | FALSE |
| robust_down | BP | GO:0055021 | regulation of cardiac muscle tissue growth | 6/1829 | 43/10880 | 0.752491196546053 | 0.978904705000625 | 0.904247311430812 | TGFBR3/GSK3A/G6PD/TGFBR1/PIM1/RBPJ | 6 | FALSE | FALSE |
| robust_down | BP | GO:0048709 | oligodendrocyte differentiation | 11/1829 | 76/10880 | 0.752652909220352 | 0.978904705000625 | 0.904247311430812 | HES1/LPAR1/TPPP/TNFRSF1B/EIF2B5/RHEB/DAAM2/CD[illegible] | 11 | FALSE | FALSE |
| robust_down | BP | GO:2000142 | regulation of DNA-templated transcription initiation | 11/1829 | 76/10880 | 0.752652909220352 | 0.978904705000625 | 0.904247311430812 | CTNNBIP1/TAF11/MED8/FOXO1/THRA/RRN3/PPM1D/TA | 11 | FALSE | FALSE |
| robust_down | BP | GO:0034243 | regulation of transcription elongation by RNA polymeras | 13/1829 | 89/10880 | 0.753102300178694 | 0.979242026954532 | 0.904558907103352 | CDK13/MED8/INTS1/PWWP2B/INTS6/TOX4/HNRNPU/E[illegible] | 13 | FALSE | FALSE |
| robust_down | BP | GO:0009247 | glycolipid biosynthetic process | 9/1829 | 63/10880 | 0.753980417827858 | 0.979642232240784 | 0.904928590232124 | PIGH/ST6GALNAC3/FUT1/B4GALT3/LARGE1/PIGW/PIGC | 9 | FALSE | FALSE |
| robust_down | BP | GO:0051881 | regulation of mitochondrial membrane potential | 9/1829 | 63/10880 | 0.753980417827858 | 0.979642232240784 | 0.904928590232124 | DCN/PID1/RACK1/SLC25A36/SMAD3/BNIP3L/SLC25A33/ | 9 | FALSE | FALSE |
| robust_down | BP | GO:1990928 | response to amino acid starvation | 9/1829 | 63/10880 | 0.753980417827858 | 0.979642232240784 | 0.904928590232124 | ATF4/SZT2/MAP3K5/SEH1L/PRKD1/PIM1/EIF2A/EIF2AK4 | 9 | FALSE | FALSE |
| robust_down | BP | GO:0070507 | regulation of microtubule cytoskeleton organization | 20/1829 | 134/10880 | 0.755049114979963 | 0.980783486133538 | 0.905982804967134 | GPSM2/TPPP/CDK5RAP2/AKAP9/RAC1/MARK2/MECP2/ | 20 | FALSE | FALSE |
| robust_down | BP | GO:0000209 | protein polyubiquitination | 40/1829 | 260/10880 | 0.757195526016155 | 0.983323726199911 | 0.908329310442766 | KBTBD2/SASH1/BIRC2/FOXO4/KEAP1/KLHL42/PELI2/R | 40 | FALSE | FALSE |

| set | ONTOLOGY | ID | Description | GeneRatio | BgRatio | pvalue | p.adjust | qvalue | geneID | Count | contains_NPPA | contains_NPPB |
|---|---|---|---|---|---|---|---|---|---|---|---|---|
| robust_down | BP | GO:0062207 | regulation of pattern recognition receptor signaling pat | 22/1829 | 147/10880 | 0.758409018946069 | 0.984651467530635 | 0.909555789917684 | PTPRS/BIRC2/GPATCH3/UFD1/BIRC3/LGR4/RNF125/NR | 22 | FALSE | FALSE |
| robust_down | BP | GO:0022037 | metencephalon development | 12/1829 | 83/10880 | 0.760180565453988 | 0.986702885084231 | 0.911450753541809 | PTPRS/LPAR1/ATIC/NCOA1/MECP2/NCOR2/PSEN1/NAG | 12 | FALSE | FALSE |
| robust_down | BP | GO:0010507 | negative regulation of autophagy | 14/1829 | 96/10880 | 0.760718871727972 | 0.987152945357402 | 0.91186648940447 | NUPR1/EP300/DEPTOR/SEC22B/NPC1/RHEB/TMEM39A/ | 14 | FALSE | FALSE |
| robust_down | BP | GO:0006626 | protein targeting to mitochondrion | 10/1829 | 70/10880 | 0.761124324216862 | 0.987181888419202 | 0.911893225087406 | SREBF1/TOMM40/MFF/RHOU/BNIP3L/GSK3A/ARIH2/RN | 10 | FALSE | FALSE |
| robust_down | BP | GO:0070534 | protein K63-linked ubiquitination | 10/1829 | 70/10880 | 0.761124324216862 | 0.987181888419202 | 0.911893225087406 | SASH1/BIRC2/UBE2E3/KCMF1/AKTIP/TAB2/ITCH/ARIH2 | 10 | FALSE | FALSE |
| robust_down | BP | GO:0043467 | regulation of generation of precursor metabolites and e | 16/1829 | 109/10880 | 0.76219325530149 | 0.988268601674566 | 0.912897058795058 | IRS1/NUPR1/IRS2/EP300/TMEM135/PRDM16/PSEN1/SL | 16 | FALSE | FALSE |
| robust_down | BP | GO:0006164 | purine nucleotide biosynthetic process | 21/1829 | 141/10880 | 0.762465859811536 | 0.988268601674566 | 0.912897058795058 | PID1/ADA/ENO1/MT-ND1/SLC4A7/ATIC/SLC25A13/MT | 21 | FALSE | FALSE |
| robust_down | BP | GO:0010972 | negative regulation of G2/M transition of mitotic cell cyc | 8/1829 | 57/10880 | 0.764542529005449 | 0.988268601674566 | 0.912897058795058 | RBBP8/FOXO4/STK35/FOXN3/RINT1/MBTPS1/RAD50/M | 8 | FALSE | FALSE |
| robust_down | BP | GO:0032886 | regulation of microtubule-based process | 29/1829 | 192/10880 | 0.765970025643086 | 0.988268601674566 | 0.912897058795058 | GPSM2/KLHL42/TPPP/CDK5RAP2/NPM1/AKAP9/RAC1/N | 29 | FALSE | FALSE |
| robust_down | BP | GO:0007095 | mitotic G2 DNA damage checkpoint signaling | 4/1829 | 30/10880 | 0.767078811938982 | 0.988268601674566 | 0.912897058795058 | FOXO4/FOXN3/RINT1/MBTPS1 | 4 | FALSE | FALSE |
| robust_down | BP | GO:0008038 | neuron recognition | 4/1829 | 30/10880 | 0.767078811938982 | 0.988268601674566 | 0.912897058795058 | YWHAZ/EMB/TNFRSF21/MEGF8 | 4 | FALSE | FALSE |
| robust_down | BP | GO:0009948 | anterior/posterior axis specification | 4/1829 | 30/10880 | 0.767078811938982 | 0.988268601674566 | 0.912897058795058 | SKI/TBX3/PCSK6/SMAD4 | 4 | FALSE | FALSE |
| robust_down | BP | GO:0010559 | regulation of glycoprotein biosynthetic process | 4/1829 | 30/10880 | 0.767078811938982 | 0.988268601674566 | 0.912897058795058 | SOAT1/ACER2/RAMP1/TM9SF2 | 4 | FALSE | FALSE |
| robust_down | BP | GO:0065002 | intracellular protein transmembrane transport | 4/1829 | 30/10880 | 0.767078811938982 | 0.988268601674566 | 0.912897058795058 | SEC63/LONP2/BCR/SRP54 | 4 | FALSE | FALSE |
| robust_down | BP | GO:0070884 | regulation of calcineurin-NFAT signaling cascade | 4/1829 | 30/10880 | 0.767078811938982 | 0.988268601674566 | 0.912897058795058 | PTBP1/PPP3CA/LMCD1/NFAT5 | 4 | FALSE | FALSE |
| robust_down | BP | GO:0106056 | regulation of calcineurin-mediated signaling | 4/1829 | 30/10880 | 0.767078811938982 | 0.988268601674566 | 0.912897058795058 | PTBP1/PPP3CA/LMCD1/NFAT5 | 4 | FALSE | FALSE |
| robust_down | BP | GO:1904861 | excitatory synapse assembly | 4/1829 | 30/10880 | 0.767078811938982 | 0.988268601674566 | 0.912897058795058 | NLGN2/PTPN13/PTPRS/CBLN1 | 4 | FALSE | FALSE |
| robust_down | BP | GO:0046031 | ADP metabolic process | 13/1829 | 90/10880 | 0.76736498317325 | 0.988268601674566 | 0.912897058795058 | NUPR1/EP300/ENO1/FOXK2/PSEN1/FOXK1/AK3/GALK1/ | 13 | FALSE | FALSE |
| robust_down | BP | GO:0061640 | cytoskeleton-dependent cytokinesis | 13/1829 | 90/10880 | 0.76736498317325 | 0.988268601674566 | 0.912897058795058 | CECR2/IST1/PLEC/RAB11A/CHMP3/EXOC3/SPTBN1/SN | 13 | FALSE | FALSE |
| robust_down | BP | GO:0034763 | negative regulation of transmembrane transport | 11/1829 | 77/10880 | 0.768016785953267 | 0.988268601674566 | 0.912897058795058 | PID1/IRS2/PPP3CA/OSR1/FMR1/GSK3A/STXBP3/PRKCE/ | 11 | FALSE | FALSE |
| robust_down | BP | GO:1901874 | negative regulation of post-translational protein modific | 11/1829 | 77/10880 | 0.768016785953267 | 0.988268601674566 | 0.912897058795058 | RELA/SPRY2/UBXN1/RPL5/MAD2L2/ARRB2/PRKCE/PPI | 11 | FALSE | FALSE |
| robust_down | BP | GO:0006308 | DNA catabolic process | 3/1829 | 23/10880 | 0.768498514093215 | 0.988268601674566 | 0.912897058795058 | CECR2/ENDOG/VPS54 | 3 | FALSE | FALSE |
| robust_down | BP | GO:0006921 | cellular component disassembly involved in execution ph | 3/1829 | 23/10880 | 0.768498514093215 | 0.988268601674566 | 0.912897058795058 | CECR2/ENDOG/VPS54 | 3 | FALSE | FALSE |
| robust_down | BP | GO:0014850 | response to muscle activity | 3/1829 | 23/10880 | 0.768498514093215 | 0.988268601674566 | 0.912897058795058 | TNS2/RYR2/ITGA5 | 3 | FALSE | FALSE |
| robust_down | BP | GO:0032212 | positive regulation of telomere maintenance via telomer | 3/1829 | 23/10880 | 0.768498514093215 | 0.988268601674566 | 0.912897058795058 | TCP1/CCT7/TNKS2 | 3 | FALSE | FALSE |
| robust_down | BP | GO:0032743 | positive regulation of interleukin-2 production | 3/1829 | 23/10880 | 0.768498514093215 | 0.988268601674566 | 0.912897058795058 | MALT1/ANXA1/SPTBN1 | 3 | FALSE | FALSE |
| robust_down | BP | GO:0045671 | negative regulation of osteoclast differentiation | 3/1829 | 23/10880 | 0.768498514093215 | 0.988268601674566 | 0.912897058795058 | MAFB/TLR4/FBN1 | 3 | FALSE | FALSE |
| robust_down | BP | GO:0046164 | alcohol catabolic process | 3/1829 | 23/10880 | 0.768498514093215 | 0.988268601674566 | 0.912897058795058 | ACSS1/SNX17/AKR1C3 | 3 | FALSE | FALSE |
| robust_down | BP | GO:0046621 | negative regulation of organ growth | 3/1829 | 23/10880 | 0.768498514093215 | 0.988268601674566 | 0.912897058795058 | GSK3A/G6PD/WWC3 | 3 | FALSE | FALSE |
| robust_down | BP | GO:0046688 | response to copper ion | 3/1829 | 23/10880 | 0.768498514093215 | 0.988268601674566 | 0.912897058795058 | DAXX/MT1E/NFE2L1 | 3 | FALSE | FALSE |
| robust_down | BP | GO:0048247 | lymphocyte chemotaxis | 3/1829 | 23/10880 | 0.768498514093215 | 0.988268601674566 | 0.912897058795058 | PLEC/CCL2/ADAM17 | 3 | FALSE | FALSE |
| robust_down | BP | GO:0050832 | defense response to fungus | 3/1829 | 23/10880 | 0.768498514093215 | 0.988268601674566 | 0.912897058795058 | JAGN1/BCL10/PLA2G5 | 3 | FALSE | FALSE |
| robust_down | BP | GO:0055023 | positive regulation of cardiac muscle tissue growth | 3/1829 | 23/10880 | 0.768498514093215 | 0.988268601674566 | 0.912897058795058 | TGFBR3/PIM1/RBPJ | 3 | FALSE | FALSE |
| robust_down | BP | GO:0060964 | regulation of miRNA-mediated gene silencing | 3/1829 | 23/10880 | 0.768498514093215 | 0.988268601674566 | 0.912897058795058 | RIPK1/ZFP36/FMR1 | 3 | FALSE | FALSE |
| robust_down | BP | GO:0009394 | 2'-deoxyribonucleotide metabolic process | 5/1829 | 37/10880 | 0.768950769150255 | 0.988268601674566 | 0.912897058795058 | DPYD/ADA/SHMT1/SAMHD1/MBD4 | 5 | FALSE | FALSE |
| robust_down | BP | GO:0033120 | positive regulation of RNA splicing | 5/1829 | 37/10880 | 0.768950769150255 | 0.988268601674566 | 0.912897058795058 | HNRNPLL/PRDX6/ZPR1/SETX/RBMXL1 | 5 | FALSE | FALSE |
| robust_down | BP | GO:0045663 | positive regulation of myoblast differentiation | 5/1829 | 37/10880 | 0.768950769150255 | 0.988268601674566 | 0.912897058795058 | LRRC8A/ACTB/MAP3K5/SMARCD2/ARID1B | 5 | FALSE | FALSE |
| robust_down | BP | GO:0006364 | rRNA processing | 31/1829 | 205/10880 | 0.769752949377959 | 0.988268601674566 | 0.912897058795058 | DHX37/TBL3/RPL5/TRMT2B/WDR74/DDX27/UTP18/RRP | 31 | FALSE | FALSE |
| robust_down | BP | GO:0030516 | regulation of axon extension | 9/1829 | 64/10880 | 0.770679412503135 | 0.988268601674566 | 0.912897058795058 | PTPRS/SHTN1/NGF/OLFM1/ARHGAP4/GDI1/NTN1/ADN | 9 | FALSE | FALSE |
| robust_down | BP | GO:0050772 | positive regulation of axonogenesis | 9/1829 | 64/10880 | 0.770679412503135 | 0.988268601674566 | 0.912897058795058 | PLXNB1/SHTN1/IST1/NGF/NRDC/GDI1/NTN1/ADNP/ME | 9 | FALSE | FALSE |
| robust_down | BP | GO:0071260 | cellular response to mechanical stimulus | 9/1829 | 64/10880 | 0.770679412503135 | 0.988268601674566 | 0.912897058795058 | LTBR/TEK/TMEM87A/BCL10/PLEC/GOT1/TLR4/BNIP3/TN | 9 | FALSE | FALSE |
| robust_down | BP | GO:0009266 | response to temperature stimulus | 19/1829 | 129/10880 | 0.771361677877548 | 0.988268601674566 | 0.912897058795058 | SCARA5/MCRIP2/CREBBP/EP300/EIF2B5/FOXO1/ACADV | 19 | FALSE | FALSE |
| robust_down | BP | GO:0016072 | rRNA metabolic process | 37/1829 | 243/10880 | 0.772378453838008 | 0.988268601674566 | 0.912897058795058 | GTF3A/DHX37/TBL3/RPL5/TRMT2B/WDR74/DDX27/UTP | 37 | FALSE | FALSE |
| robust_down | BP | GO:0030514 | negative regulation of BMP signaling pathway | 6/1829 | 44/10880 | 0.772443492536977 | 0.988268601674566 | 0.912897058795058 | SKI/LEMD3/PPARG/FBN1/RBPMS2/TMEM53 | 6 | FALSE | FALSE |
| robust_down | BP | GO:0044818 | mitotic G2/M transition checkpoint | 6/1829 | 44/10880 | 0.772443492536977 | 0.988268601674566 | 0.912897058795058 | RBBP8/FOXO4/FOXN3/RINT1/MBTPS1/RAD50 | 6 | FALSE | FALSE |
| robust_down | BP | GO:0071763 | nuclear membrane organization | 6/1829 | 44/10880 | 0.772443492536977 | 0.988268601674566 | 0.912897058795058 | TOR1B/ANKLE2/UBXN2A/CHMP3/RCC1/LPIN1 | 6 | FALSE | FALSE |
| robust_down | BP | GO:0072665 | protein localization to vacuole | 14/1829 | 97/10880 | 0.774231756367107 | 0.988268601674566 | 0.912897058795058 | SH3BP4/PTPN23/SZT2/SNX16/HGS/VPS37C/PIK3R4/KC | 14 | FALSE | FALSE |
| robust_down | BP | GO:2000781 | positive regulation of double-strand break repair | 12/1829 | 84/10880 | 0.774657504910935 | 0.988268601674566 | 0.912897058795058 | CREBBP/EPC1/RIF1/SIRT1/TRRAP/ACTB/MAD2L2/MDC1 | 12 | FALSE | FALSE |
| robust_down | BP | GO:1901292 | nucleoside phosphate catabolic process | 23/1829 | 155/10880 | 0.776314896324326 | 0.988268601674566 | 0.912897058795058 | MGAT1/NUPR1/DPYD/EP300/ADA/ENO1/NUDT4/PDE4A | 23 | FALSE | FALSE |
| robust_down | BP | GO:0006103 | 2-oxoglutarate metabolic process | 2/1829 | 16/10880 | 0.777496780746883 | 0.988268601674566 | 0.912897058795058 | GOT1/OGDH | 2 | FALSE | FALSE |
| robust_down | BP | GO:0007263 | nitric oxide mediated signal transduction | 2/1829 | 16/10880 | 0.777496780746883 | 0.988268601674566 | 0.912897058795058 | GUCY1A2/CD36 | 2 | FALSE | FALSE |
| robust_down | BP | GO:0007398 | ectoderm development | 2/1829 | 16/10880 | 0.777496780746883 | 0.988268601674566 | 0.912897058795058 | TPT1/ZBTB7B | 2 | FALSE | FALSE |
| robust_down | BP | GO:0008090 | retrograde axonal transport | 2/1829 | 16/10880 | 0.777496780746883 | 0.988268601674566 | 0.912897058795058 | NDEL1/DYNC1H1 | 2 | FALSE | FALSE |
| robust_down | BP | GO:0009223 | pyrimidine deoxyribonucleotide catabolic process | 2/1829 | 16/10880 | 0.777496780746883 | 0.988268601674566 | 0.912897058795058 | DPYD/MBD4 | 2 | FALSE | FALSE |
| robust_down | BP | GO:0010714 | positive regulation of collagen metabolic process | 2/1829 | 16/10880 | 0.777496780746883 | 0.988268601674566 | 0.912897058795058 | VSIR/RGCC | 2 | FALSE | FALSE |
| robust_down | BP | GO:0016973 | poly(A)+ mRNA export from nucleus | 2/1829 | 16/10880 | 0.777496780746883 | 0.988268601674566 | 0.912897058795058 | THOC2/MCM3AP | 2 | FALSE | FALSE |
| robust_down | BP | GO:0030812 | negative regulation of nucleotide catabolic process | 2/1829 | 16/10880 | 0.777496780746883 | 0.988268601674566 | 0.912897058795058 | NUPR1/GIT1 | 2 | FALSE | FALSE |
| robust_down | BP | GO:0032510 | endosome to lysosome transport via multivesicular body | 2/1829 | 16/10880 | 0.777496780746883 | 0.988268601674566 | 0.912897058795058 | LYST/CHMP3 | 2 | FALSE | FALSE |
| robust_down | BP | GO:0033122 | negative regulation of purine nucleotide catabolic proce | 2/1829 | 16/10880 | 0.777496780746883 | 0.988268601674566 | 0.912897058795058 | NUPR1/GIT1 | 2 | FALSE | FALSE |
| robust_down | BP | GO:0035332 | positive regulation of hippo signaling | 2/1829 | 16/10880 | 0.777496780746883 | 0.988268601674566 | 0.912897058795058 | DLG5/YWHAE | 2 | FALSE | FALSE |
| robust_down | BP | GO:0035973 | aggrephagy | 2/1829 | 16/10880 | 0.777496780746883 | 0.988268601674566 | 0.912897058795058 | WDR81/HTT | 2 | FALSE | FALSE |
| robust_down | BP | GO:0036507 | protein demannosylation | 2/1829 | 16/10880 | 0.777496780746883 | 0.988268601674566 | 0.912897058795058 | MAN1A1/EDEM2 | 2 | FALSE | FALSE |

| set | ONTOLOGY | ID | Description | GeneRatio | BgRatio | pvalue | p.adjust | qvalue | geneID | Count | contains_NPPA | contains_NPPB |
|---|---|---|---|---|---|---|---|---|---|---|---|---|
| robust_down | BP | GO:0036508 | protein alpha-1,2-demannosylation | 2/1829 | 16/10880 | 0.777496780746883 | 0.988268601674566 | 0.912897058795058 | MAN1A1/EDEM2 | 2 | FALSE | FALSE |
| robust_down | BP | GO:0042462 | eye photoreceptor cell development | 2/1829 | 16/10880 | 0.777496780746883 | 0.988268601674566 | 0.912897058795058 | MYO7A/NAGLU | 2 | FALSE | FALSE |
| robust_down | BP | GO:0042832 | defense response to protozoan | 2/1829 | 16/10880 | 0.777496780746883 | 0.988268601674566 | 0.912897058795058 | BCL3/LYST | 2 | FALSE | FALSE |
| robust_down | BP | GO:0044314 | protein K27-linked ubiquitination | 2/1829 | 16/10880 | 0.777496780746883 | 0.988268601674566 | 0.912897058795058 | KCMF1/OTUD4 | 2 | FALSE | FALSE |
| robust_down | BP | GO:0045820 | negative regulation of glycolytic process | 2/1829 | 16/10880 | 0.777496780746883 | 0.988268601674566 | 0.912897058795058 | NUPR1/GIT1 | 2 | FALSE | FALSE |
| robust_down | BP | GO:0046485 | ether lipid metabolic process | 2/1829 | 16/10880 | 0.777496780746883 | 0.988268601674566 | 0.912897058795058 | FASN/LPCAT2 | 2 | FALSE | FALSE |
| robust_down | BP | GO:0048268 | clathrin coat assembly | 2/1829 | 16/10880 | 0.777496780746883 | 0.988268601674566 | 0.912897058795058 | EPS15/FCHO2 | 2 | FALSE | FALSE |
| robust_down | BP | GO:0048596 | embryonic camera-type eye morphogenesis | 2/1829 | 16/10880 | 0.777496780746883 | 0.988268601674566 | 0.912897058795058 | SP3/ALDH1A3 | 2 | FALSE | FALSE |
| robust_down | BP | GO:0050433 | regulation of catecholamine secretion | 2/1829 | 16/10880 | 0.777496780746883 | 0.988268601674566 | 0.912897058795058 | ADRA2B/KCNB1 | 2 | FALSE | FALSE |
| robust_down | BP | GO:0060669 | embryonic placenta morphogenesis | 2/1829 | 16/10880 | 0.777496780746883 | 0.988268601674566 | 0.912897058795058 | NCOA1/SOCS3 | 2 | FALSE | FALSE |
| robust_down | BP | GO:0060795 | cell fate commitment involved in formation of primary g | 2/1829 | 16/10880 | 0.777496780746883 | 0.988268601674566 | 0.912897058795058 | KLF4/SOX17 | 2 | FALSE | FALSE |
| robust_down | BP | GO:0061003 | positive regulation of dendritic spine morphogenesis | 2/1829 | 16/10880 | 0.777496780746883 | 0.988268601674566 | 0.912897058795058 | BAIAP2/DBN1 | 2 | FALSE | FALSE |
| robust_down | BP | GO:0061577 | calcium ion transmembrane transport via high voltage-g | 2/1829 | 16/10880 | 0.777496780746883 | 0.988268601674566 | 0.912897058795058 | G6PD/SESTD1 | 2 | FALSE | FALSE |
| robust_down | BP | GO:0072567 | chemokine (C-X-C motif) ligand 2 production | 2/1829 | 16/10880 | 0.777496780746883 | 0.988268601674566 | 0.912897058795058 | KLF4/TLR4 | 2 | FALSE | FALSE |
| robust_down | BP | GO:0097494 | regulation of vesicle size | 2/1829 | 16/10880 | 0.777496780746883 | 0.988268601674566 | 0.912897058795058 | RAB22A/CHMP3 | 2 | FALSE | FALSE |
| robust_down | BP | GO:0098703 | calcium ion import across plasma membrane | 2/1829 | 16/10880 | 0.777496780746883 | 0.988268601674566 | 0.912897058795058 | CACNA1H/PPP3CA | 2 | FALSE | FALSE |
| robust_down | BP | GO:0098760 | response to interleukin-7 | 2/1829 | 16/10880 | 0.777496780746883 | 0.988268601674566 | 0.912897058795058 | ATIC/PDIA3 | 2 | FALSE | FALSE |
| robust_down | BP | GO:0098810 | neurotransmitter reuptake | 2/1829 | 16/10880 | 0.777496780746883 | 0.988268601674566 | 0.912897058795058 | SLC22A3/CLN8 | 2 | FALSE | FALSE |
| robust_down | BP | GO:1902656 | calcium ion import into cytosol | 2/1829 | 16/10880 | 0.777496780746883 | 0.988268601674566 | 0.912897058795058 | CACNA1H/PPP3CA | 2 | FALSE | FALSE |
| robust_down | BP | GO:1902992 | negative regulation of amyloid precursor protein catabo | 2/1829 | 16/10880 | 0.777496780746883 | 0.988268601674566 | 0.912897058795058 | FLOT2/SPON1 | 2 | FALSE | FALSE |
| robust_down | BP | GO:1903318 | negative regulation of protein maturation | 2/1829 | 16/10880 | 0.777496780746883 | 0.988268601674566 | 0.912897058795058 | GAS1/FURIN | 2 | FALSE | FALSE |
| robust_down | BP | GO:1905874 | regulation of postsynaptic density organization | 2/1829 | 16/10880 | 0.777496780746883 | 0.988268601674566 | 0.912897058795058 | PTPRS/CBLN1 | 2 | FALSE | FALSE |
| robust_down | BP | GO:2000341 | regulation of chemokine (C-X-C motif) ligand 2 producti | 2/1829 | 16/10880 | 0.777496780746883 | 0.988268601674566 | 0.912897058795058 | KLF4/TLR4 | 2 | FALSE | FALSE |
| robust_down | BP | GO:2001224 | positive regulation of neuron migration | 2/1829 | 16/10880 | 0.777496780746883 | 0.988268601674566 | 0.912897058795058 | SHTN1/FLNA | 2 | FALSE | FALSE |
| robust_down | BP | GO:0000723 | telomere maintenance | 20/1829 | 136/10880 | 0.778123860785707 | 0.988821764396733 | 0.913408033869289 | KLF4/WRN/TNKS1BP1/HNRNPA2B1/RIF1/CDK2/XRCC5/ | 20 | FALSE | FALSE |
| robust_down | BP | GO:0002709 | regulation of T cell mediated immunity | 8/1829 | 58/10880 | 0.781558422527254 | 0.98938732346422 | 0.913930459866037 | MALT1/TNFRSF1B/CD55/AZGP1/IL1R1/IL18R1/NECTIN2 | 8 | FALSE | FALSE |
| robust_down | BP | GO:0051279 | regulation of release of sequestered calcium ion into cyt | 8/1829 | 58/10880 | 0.781558422527254 | 0.98938732346422 | 0.913930459866037 | NGF/PDPK1/JPH1/F2RL3/PRKCE/PRKD1/RYR2/HTT | 8 | FALSE | FALSE |
| robust_down | BP | GO:0090559 | regulation of membrane permeability | 8/1829 | 58/10880 | 0.781558422527254 | 0.98938732346422 | 0.913930459866037 | SLC25A4/BNIP3L/GSK3A/RHOT1/ACAA2/APOLD1/BNIP3 | 8 | FALSE | FALSE |
| robust_down | BP | GO:1902750 | negative regulation of cell cycle G2/M phase transition | 8/1829 | 58/10880 | 0.781558422527254 | 0.98938732346422 | 0.913930459866037 | RBBP8/FOXO4/STK35/FOXN3/RINT1/MBTPS1/RAD50/M | 8 | FALSE | FALSE |
| robust_down | BP | GO:0045824 | negative regulation of innate immune response | 11/1829 | 78/10880 | 0.782702343583448 | 0.98938732346422 | 0.913930459866037 | SERPING1/MCOLN1/YWHAZ/DDX39A/PPARG/ARRB2/SA | 11 | FALSE | FALSE |
| robust_down | BP | GO:0006885 | regulation of pH | 9/1829 | 65/10880 | 0.786552632716448 | 0.98938732346422 | 0.913930459866037 | SLC9A7/ATP6V0A1/SLC4A7/HVCN1/SLC4A2/ATP6AP2/T | 9 | FALSE | FALSE |
| robust_down | BP | GO:0006939 | smooth muscle contraction | 9/1829 | 65/10880 | 0.786552632716448 | 0.98938732346422 | 0.913930459866037 | ADA/TBX3/ADRA2B/RAP1GDS1/PTGER3/APBB1/APBB2/ | 9 | FALSE | FALSE |
| robust_down | BP | GO:0070897 | transcription preinitiation complex assembly | 9/1829 | 65/10880 | 0.786552632716448 | 0.98938732346422 | 0.913930459866037 | TAF11/MED8/NFKBIZ/THRA/RRN3/TAF1B/TAF4B/BAZ2A | 9 | FALSE | FALSE |
| robust_down | BP | GO:0044282 | small molecule catabolic process | 38/1829 | 251/10880 | 0.786774172151863 | 0.98938732346422 | 0.913930459866037 | MGAT1/IRS1/IRS2/DPYD/LPIN2/HSD17B4/SLC27A4/A | 38 | FALSE | FALSE |
| robust_down | BP | GO:0032204 | regulation of telomere maintenance | 14/1829 | 98/10880 | 0.787209419946955 | 0.98938732346422 | 0.913930459866037 | KLF4/HNRNPA2B1/XRCC5/NSMCE2/MAPKAPK5/MAP3K4 | 14 | FALSE | FALSE |
| robust_down | BP | GO:0032784 | regulation of DNA-templated transcription elongation | 14/1829 | 98/10880 | 0.787209419946955 | 0.98938732346422 | 0.913930459866037 | CDK13/MED8/SETD5/INTS1/PWWP2B/INTS6/TOX4/HNR | 14 | FALSE | FALSE |
| robust_down | BP | GO:0051302 | regulation of cell division | 18/1829 | 124/10880 | 0.787811939434311 | 0.98938732346422 | 0.913930459866037 | RACK1/PTCH1/PKP4/AHCTF1/SOX17/NCOA3/PIK3R4/CA | 18 | FALSE | FALSE |
| robust_down | BP | GO:0006400 | tRNA modification | 12/1829 | 85/10880 | 0.788512241708748 | 0.98938732346422 | 0.913930459866037 | DUS1L/TRMT44/GON7/TRMT61A/METTL1/KTI12/MTO1/ | 12 | FALSE | FALSE |
| robust_down | BP | GO:0016054 | organic acid catabolic process | 25/1829 | 169/10880 | 0.789011562508369 | 0.98938732346422 | 0.913930459866037 | IRS1/IRS2/LPIN2/HSD17B4/SLC27A4/ACACB/MPST/B | 25 | FALSE | FALSE |
| robust_down | BP | GO:0046395 | carboxylic acid catabolic process | 25/1829 | 169/10880 | 0.789011562508369 | 0.98938732346422 | 0.913930459866037 | IRS1/IRS2/LPIN2/HSD17B4/SLC27A4/ACACB/MPST/B | 25 | FALSE | FALSE |
| robust_down | BP | GO:0006749 | glutathione metabolic process | 5/1829 | 38/10880 | 0.789384563199895 | 0.98938732346422 | 0.913930459866037 | GGT5/SLC1A1/GSTM4/G6PD/NFE2L1 | 5 | FALSE | FALSE |
| robust_down | BP | GO:0009064 | glutamine family amino acid metabolic process | 5/1829 | 38/10880 | 0.789384563199895 | 0.98938732346422 | 0.913930459866037 | GLUL/MECP2/GLUD1/GOT1/FPGS | 5 | FALSE | FALSE |
| robust_down | BP | GO:0009262 | deoxyribonucleotide metabolic process | 5/1829 | 38/10880 | 0.789384563199895 | 0.98938732346422 | 0.913930459866037 | DPYD/ADA/SHMT1/SAMHD1/MBD4 | 5 | FALSE | FALSE |
| robust_down | BP | GO:0010907 | positive regulation of glucose metabolic process | 5/1829 | 38/10880 | 0.789384563199895 | 0.98938732346422 | 0.913930459866037 | IRS1/IRS2/FOXO1/SIRT1/PPP4R3B | 5 | FALSE | FALSE |
| robust_down | BP | GO:0030488 | tRNA methylation | 5/1829 | 38/10880 | 0.789384563199895 | 0.98938732346422 | 0.913930459866037 | TRMT44/TRMT61A/METTL1/MTO1/THADA | 5 | FALSE | FALSE |
| robust_down | BP | GO:0046148 | pigment biosynthetic process | 5/1829 | 38/10880 | 0.789384563199895 | 0.98938732346422 | 0.913930459866037 | ABCB7/HMBS/NFE2L1/SLC11A2/ALAS1 | 5 | FALSE | FALSE |
| robust_down | BP | GO:0000154 | rRNA modification | 4/1829 | 31/10880 | 0.789620524472332 | 0.98938732346422 | 0.913930459866037 | TRMT2B/RPUSD1/FBL/FTSJ3 | 4 | FALSE | FALSE |
| robust_down | BP | GO:0006891 | intra-Golgi vesicle-mediated transport | 4/1829 | 31/10880 | 0.789620524472332 | 0.98938732346422 | 0.913930459866037 | NAPA/GOLGA5/COG2/COG1 | 4 | FALSE | FALSE |
| robust_down | BP | GO:0010830 | regulation of myotube differentiation | 4/1829 | 31/10880 | 0.789620524472332 | 0.98938732346422 | 0.913930459866037 | MAML1/NACA/MMP14/XBP1 | 4 | FALSE | FALSE |
| robust_down | BP | GO:0030850 | prostate gland development | 4/1829 | 31/10880 | 0.789620524472332 | 0.98938732346422 | 0.913930459866037 | MMP2/PTCH1/SERPINF1/RARA | 4 | FALSE | FALSE |
| robust_down | BP | GO:0046578 | regulation of Ras protein signal transduction | 4/1829 | 31/10880 | 0.789620524472332 | 0.98938732346422 | 0.913930459866037 | SPRY2/CSF1/SYDE2/NGF | 4 | FALSE | FALSE |
| robust_down | BP | GO:0050775 | positive regulation of dendrite morphogenesis | 4/1829 | 31/10880 | 0.789620524472332 | 0.98938732346422 | 0.913930459866037 | PARP6/BAIAP2/ANKRD27/DBN1 | 4 | FALSE | FALSE |
| robust_down | BP | GO:0060306 | regulation of membrane repolarization | 4/1829 | 31/10880 | 0.789620524472332 | 0.98938732346422 | 0.913930459866037 | KCNIP2/AKAP9/YWHAE/FLNA | 4 | FALSE | FALSE |
| robust_down | BP | GO:0060428 | lung epithelium development | 4/1829 | 31/10880 | 0.789620524472332 | 0.98938732346422 | 0.913930459866037 | THRA/ERRFI1/PKD1/RBPJ | 4 | FALSE | FALSE |
| robust_down | BP | GO:0070316 | regulation of G0 to G1 transition | 4/1829 | 31/10880 | 0.789620524472332 | 0.98938732346422 | 0.913930459866037 | FOXO4/ACTB/SMARCD2/ARID1B | 4 | FALSE | FALSE |
| robust_down | BP | GO:0150146 | cell junction disassembly | 4/1829 | 31/10880 | 0.789620524472332 | 0.98938732346422 | 0.913930459866037 | C3/STON1/RHOU/TGFBR1 | 4 | FALSE | FALSE |
| robust_down | BP | GO:2000403 | positive regulation of lymphocyte migration | 4/1829 | 31/10880 | 0.789620524472332 | 0.98938732346422 | 0.913930459866037 | ABL2/SELENOK/RHOA/ADAM17 | 4 | FALSE | FALSE |
| robust_down | BP | GO:0009150 | purine ribonucleotide metabolic process | 40/1829 | 264/10880 | 0.790215639171736 | 0.98938732346422 | 0.913930459866037 | PID1/NUPR1/EP300/ADA/ENO1/MT-ND1/NUDT4/ATIC/ | 40 | FALSE | FALSE |
| robust_down | BP | GO:0002704 | negative regulation of leukocyte mediated immunity | 6/1829 | 45/10880 | 0.791166746282121 | 0.98938732346422 | 0.913930459866037 | ARRB2/SERPINB9/BCR/NECTIN2/BCL6/NCKAP1L | 6 | FALSE | FALSE |
| robust_down | BP | GO:0033013 | tetrapyrrole metabolic process | 6/1829 | 45/10880 | 0.791166746282121 | 0.98938732346422 | 0.913930459866037 | ABCB7/HMBS/NFE2L1/SLC11A2/HMOX2/ALAS1 | 6 | FALSE | FALSE |
| robust_down | BP | GO:0070228 | regulation of lymphocyte apoptotic process | 6/1829 | 45/10880 | 0.791166746282121 | 0.98938732346422 | 0.913930459866037 | IRS2/ADA/BCL3/BCL10/TSC22D3/BCL6 | 6 | FALSE | FALSE |
| robust_down | BP | GO:0043408 | regulation of MAPK cascade | 68/1829 | 439/10880 | 0.792840670191705 | 0.98938732346422 | 0.913930459866037 | LTBR/KLF4/SPRY2/EGFR/SASH1/ID1/ICAM1/LPAR1/AK | 68 | FALSE | FALSE |

| set | ONTOLOGY | ID | Description | GeneRatio | BgRatio | pvalue | p.adjust | qvalue | geneID | Count | contains_NPPA | contains_NPPB |
|---|---|---|---|---|---|---|---|---|---|---|---|---|
| robust_down | BP | GO:0003231 | cardiac ventricle development | 15/1829 | 105/10880 | 0.793139354776433 | 0.98938732346422 | 0.913930459866037 | HES1/NACA/TGFBR3/TBX3/TGFBR2/MYH6/ENG/GSK3A/ | 15 | FALSE | FALSE |
| robust_down | BP | GO:0001914 | regulation of T cell mediated cytotoxicity | 3/1829 | 24/10880 | 0.793705693648973 | 0.98938732346422 | 0.913930459866037 | AZGP1/NECTIN2/NCKAP1L | 3 | FALSE | FALSE |
| robust_down | BP | GO:0007435 | salivary gland morphogenesis | 3/1829 | 24/10880 | 0.793705693648973 | 0.98938732346422 | 0.913930459866037 | EGFR/LAMA5/EDA | 3 | FALSE | FALSE |
| robust_down | BP | GO:0019083 | viral transcription | 3/1829 | 24/10880 | 0.793705693648973 | 0.98938732346422 | 0.913930459866037 | ZFP36/DHX9/HEXIM1 | 3 | FALSE | FALSE |
| robust_down | BP | GO:0034643 | establishment of mitochondrion localization, microtubu | 3/1829 | 24/10880 | 0.793705693648973 | 0.98938732346422 | 0.913930459866037 | SYBU/RHOT1/LRPPRC | 3 | FALSE | FALSE |
| robust_down | BP | GO:0043303 | mast cell degranulation | 3/1829 | 24/10880 | 0.793705693648973 | 0.98938732346422 | 0.913930459866037 | GATA2/PDPK1/VAMP8 | 3 | FALSE | FALSE |
| robust_down | BP | GO:0047497 | mitochondrion transport along microtubule | 3/1829 | 24/10880 | 0.793705693648973 | 0.98938732346422 | 0.913930459866037 | SYBU/RHOT1/LRPPRC | 3 | FALSE | FALSE |
| robust_down | BP | GO:0098698 | postsynaptic specialization assembly | 3/1829 | 24/10880 | 0.793705693648973 | 0.98938732346422 | 0.913930459866037 | NLGN2/PTPRS/CBLN1 | 3 | FALSE | FALSE |
| robust_down | BP | GO:1900368 | regulation of post-transcriptional gene silencing by reg | 3/1829 | 24/10880 | 0.793705693648973 | 0.98938732346422 | 0.913930459866037 | RIPK1/ZFP36/FMR1 | 3 | FALSE | FALSE |
| robust_down | BP | GO:0022898 | regulation of transmembrane transporter activity | 7/1829 | 52/10880 | 0.794081679257021 | 0.98938732346422 | 0.913930459866037 | WNK3/AHNAK/TCAF1/FMR1/PIM1/HTT/ACTN4 | 7 | FALSE | FALSE |
| robust_down | BP | GO:0042310 | vasoconstriction | 7/1829 | 52/10880 | 0.794081679257021 | 0.98938732346422 | 0.913930459866037 | MMP2/AGTR1/ADRA2B/RAP1GDS1/ECE1/RHOA/CD38 | 7 | FALSE | FALSE |
| robust_down | BP | GO:0061337 | cardiac conduction | 11/1829 | 79/10880 | 0.796712458649918 | 0.98938732346422 | 0.913930459866037 | JUP/AKAP9/ATP2A2/DSG2/YWHAE/ATP1A1/FLNA/KCND | 11 | FALSE | FALSE |
| robust_down | BP | GO:0031113 | regulation of microtubule polymerization | 8/1829 | 59/10880 | 0.797653601447838 | 0.98938732346422 | 0.913930459866037 | CDK5RAP2/AKAP9/RAC1/MECP2/TUBB4A/HAUS2/MET/[illegible] | 8 | FALSE | FALSE |
| robust_down | BP | GO:0045661 | regulation of myoblast differentiation | 8/1829 | 59/10880 | 0.797653601447838 | 0.98938732346422 | 0.913930459866037 | TBX3/FLOT2/LRRC8A/ACTB/MAP3K5/SMARCD2/ARID1B/ | 8 | FALSE | FALSE |
| robust_down | BP | GO:0046849 | bone remodeling | 8/1829 | 59/10880 | 0.797653601447838 | 0.98938732346422 | 0.913930459866037 | PTH1R/LGR4/SYT7/EPHA2/SLC4A2/NOX4/TPP1/CD38 | 8 | FALSE | FALSE |
| robust_down | BP | GO:0061982 | meiosis I cell cycle process | 8/1829 | 59/10880 | 0.797653601447838 | 0.98938732346422 | 0.913930459866037 | STK35/MSH6/FOXJ2/BAG6/SLC2A8/RAD50/UBR2/TDRD9 | 8 | FALSE | FALSE |
| robust_down | BP | GO:1901880 | negative regulation of protein depolymerization | 8/1829 | 59/10880 | 0.797653601447838 | 0.98938732346422 | 0.913930459866037 | GSN/EPS8/TMOD3/TMOD1/SPTBN1/TRIOBP/ADD1/FLII | 8 | FALSE | FALSE |
| robust_down | BP | GO:0097553 | calcium ion transmembrane import into cytosol | 16/1829 | 112/10880 | 0.798852492548731 | 0.98938732346422 | 0.913930459866037 | MCOLN1/CACNA1H/PPP3CA/NGF/PKD2/ITPR2/PDPK1/J[illegible] | 16 | FALSE | FALSE |
| robust_down | BP | GO:2001236 | regulation of extrinsic apoptotic signaling pathway | 18/1829 | 125/10880 | 0.798949755744125 | 0.98938732346422 | 0.913930459866037 | LTBR/KLF4/RELA/ICAM1/RIPK1/DEPTOR/MADD/RAF1/B[illegible] | 18 | FALSE | FALSE |
| robust_down | BP | GO:0009135 | purine nucleoside diphosphate metabolic process | 14/1829 | 99/10880 | 0.799653176440247 | 0.98938732346422 | 0.913930459866037 | NUPR1/EP300/ENO1/CASK/FOXK2/PSEN1/FOXK1/AK3/G | 14 | FALSE | FALSE |
| robust_down | BP | GO:0009179 | purine ribonucleoside diphosphate metabolic process | 14/1829 | 99/10880 | 0.799653176440247 | 0.98938732346422 | 0.913930459866037 | NUPR1/EP300/ENO1/CASK/FOXK2/PSEN1/FOXK1/AK3/G | 14 | FALSE | FALSE |
| robust_down | BP | GO:2000058 | regulation of ubiquitin-dependent protein catabolic proc | 22/1829 | 151/10880 | 0.800889606029426 | 0.98938732346422 | 0.913930459866037 | RACK1/KEAP1/DVL1/UBXN1/RPL5/BAG6/ZER1/SIRT1/CD | 22 | FALSE | FALSE |
| robust_down | BP | GO:0002690 | positive regulation of leukocyte chemotaxis | 9/1829 | 66/10880 | 0.801607543501856 | 0.98938732346422 | 0.913930459866037 | CSF1/RAC1/CREB3/C3AR1/PTK2/CMKLR1/CCL2/NCKAP1 | 9 | FALSE | FALSE |
| robust_down | BP | GO:0062208 | positive regulation of pattern recognition receptor sign | 9/1829 | 66/10880 | 0.801607543501856 | 0.98938732346422 | 0.913930459866037 | LRCH4/GDI1/CD14/YWHAE/TLR4/PRKD1/ZDHHC9/MAVS | 9 | FALSE | FALSE |
| robust_down | BP | GO:0060047 | heart contraction | 29/1829 | 196/10880 | 0.802952639486532 | 0.98938732346422 | 0.913930459866037 | GSN/SREBF1/JUP/ADA/KCNIP2/EPAS1/CACNA1H/SCN3 | 29 | FALSE | FALSE |
| robust_down | BP | GO:1903046 | meiotic cell cycle process | 15/1829 | 106/10880 | 0.804976334498389 | 0.98938732346422 | 0.913930459866037 | RAD1/STK35/MSH6/MARF1/FOXJ2/BAG6/SLC2A8/MSX1 | 15 | FALSE | FALSE |
| robust_down | BP | GO:0071806 | protein transmembrane transport | 10/1829 | 73/10880 | 0.805776039010651 | 0.98938732346422 | 0.913930459866037 | SEC63/TOMM40/AZGP1/LONP2/CHCHD4/ABCA1/TIMM[illegible] | 10 | FALSE | FALSE |
| robust_down | BP | GO:0000425 | pexophagy | 2/1829 | 17/10880 | 0.806102814550607 | 0.98938732346422 | 0.913930459866037 | PIK3R4/ATG2B | 2 | FALSE | FALSE |
| robust_down | BP | GO:0003184 | pulmonary valve morphogenesis | 2/1829 | 17/10880 | 0.806102814550607 | 0.98938732346422 | 0.913930459866037 | ADAMTS5/HEYL | 2 | FALSE | FALSE |
| robust_down | BP | GO:0006907 | pinocytosis | 2/1829 | 17/10880 | 0.806102814550607 | 0.98938732346422 | 0.913930459866037 | AXL/ANKFY1 | 2 | FALSE | FALSE |
| robust_down | BP | GO:0015936 | coenzyme A metabolic process | 2/1829 | 17/10880 | 0.806102814550607 | 0.98938732346422 | 0.913930459866037 | COASY/PANK4 | 2 | FALSE | FALSE |
| robust_down | BP | GO:0030242 | autophagy of peroxisome | 2/1829 | 17/10880 | 0.806102814550607 | 0.98938732346422 | 0.913930459866037 | PIK3R4/ATG2B | 2 | FALSE | FALSE |
| robust_down | BP | GO:0030859 | polarized epithelial cell differentiation | 2/1829 | 17/10880 | 0.806102814550607 | 0.98938732346422 | 0.913930459866037 | DLG5/RHOA | 2 | FALSE | FALSE |
| robust_down | BP | GO:0031069 | hair follicle morphogenesis | 2/1829 | 17/10880 | 0.806102814550607 | 0.98938732346422 | 0.913930459866037 | SNAI1/NAGLU | 2 | FALSE | FALSE |
| robust_down | BP | GO:0032495 | response to muramyl dipeptide | 2/1829 | 17/10880 | 0.806102814550607 | 0.98938732346422 | 0.913930459866037 | RELA/NFKBIA | 2 | FALSE | FALSE |
| robust_down | BP | GO:0032633 | interleukin-4 production | 2/1829 | 17/10880 | 0.806102814550607 | 0.98938732346422 | 0.913930459866037 | RARA/CEBPB | 2 | FALSE | FALSE |
| robust_down | BP | GO:0032673 | regulation of interleukin-4 production | 2/1829 | 17/10880 | 0.806102814550607 | 0.98938732346422 | 0.913930459866037 | RARA/CEBPB | 2 | FALSE | FALSE |
| robust_down | BP | GO:0032703 | negative regulation of interleukin-2 production | 2/1829 | 17/10880 | 0.806102814550607 | 0.98938732346422 | 0.913930459866037 | ZFP36/EZR | 2 | FALSE | FALSE |
| robust_down | BP | GO:0032928 | regulation of superoxide anion generation | 2/1829 | 17/10880 | 0.806102814550607 | 0.98938732346422 | 0.913930459866037 | PRKCD/PRKCE | 2 | FALSE | FALSE |
| robust_down | BP | GO:0032930 | positive regulation of superoxide anion generation | 2/1829 | 17/10880 | 0.806102814550607 | 0.98938732346422 | 0.913930459866037 | PRKCD/PRKCE | 2 | FALSE | FALSE |
| robust_down | BP | GO:0035455 | response to interferon-alpha | 2/1829 | 17/10880 | 0.806102814550607 | 0.98938732346422 | 0.913930459866037 | AXL/IFITM2 | 2 | FALSE | FALSE |
| robust_down | BP | GO:0039694 | viral RNA genome replication | 2/1829 | 17/10880 | 0.806102814550607 | 0.98938732346422 | 0.913930459866037 | FMR1/INPP5K | 2 | FALSE | FALSE |
| robust_down | BP | GO:0046596 | regulation of viral entry into host cell | 2/1829 | 17/10880 | 0.806102814550607 | 0.98938732346422 | 0.913930459866037 | FURIN/NECTIN2 | 2 | FALSE | FALSE |
| robust_down | BP | GO:0046827 | positive regulation of protein export from nucleus | 2/1829 | 17/10880 | 0.806102814550607 | 0.98938732346422 | 0.913930459866037 | YWHAE/PRKD1 | 2 | FALSE | FALSE |
| robust_down | BP | GO:0050927 | positive regulation of positive chemotaxis | 2/1829 | 17/10880 | 0.806102814550607 | 0.98938732346422 | 0.913930459866037 | SMAD3/CREB3 | 2 | FALSE | FALSE |
| robust_down | BP | GO:0055022 | negative regulation of cardiac muscle tissue growth | 2/1829 | 17/10880 | 0.806102814550607 | 0.98938732346422 | 0.913930459866037 | GSK3A/G6PD | 2 | FALSE | FALSE |
| robust_down | BP | GO:0060142 | regulation of syncytium formation by plasma membrane | 2/1829 | 17/10880 | 0.806102814550607 | 0.98938732346422 | 0.913930459866037 | EHD2/PLEKHO1 | 2 | FALSE | FALSE |
| robust_down | BP | GO:0061050 | regulation of cell growth involved in cardiac muscle cel | 2/1829 | 17/10880 | 0.806102814550607 | 0.98938732346422 | 0.913930459866037 | GSK3A/G6PD | 2 | FALSE | FALSE |
| robust_down | BP | GO:0061117 | negative regulation of heart growth | 2/1829 | 17/10880 | 0.806102814550607 | 0.98938732346422 | 0.913930459866037 | GSK3A/G6PD | 2 | FALSE | FALSE |
| robust_down | BP | GO:0070875 | positive regulation of glycogen metabolic process | 2/1829 | 17/10880 | 0.806102814550607 | 0.98938732346422 | 0.913930459866037 | IRS1/IRS2 | 2 | FALSE | FALSE |
| robust_down | BP | GO:0071103 | DNA conformation change | 2/1829 | 17/10880 | 0.806102814550607 | 0.98938732346422 | 0.913930459866037 | WRN/HNRNPA2B1 | 2 | FALSE | FALSE |
| robust_down | BP | GO:0072662 | protein localization to peroxisome | 2/1829 | 17/10880 | 0.806102814550607 | 0.98938732346422 | 0.913930459866037 | LONP2/RAB8B | 2 | FALSE | FALSE |
| robust_down | BP | GO:0086014 | atrial cardiac muscle cell action potential | 2/1829 | 17/10880 | 0.806102814550607 | 0.98938732346422 | 0.913930459866037 | FLNA/RYR2 | 2 | FALSE | FALSE |
| robust_down | BP | GO:0086026 | atrial cardiac muscle cell to AV node cell signaling | 2/1829 | 17/10880 | 0.806102814550607 | 0.98938732346422 | 0.913930459866037 | FLNA/RYR2 | 2 | FALSE | FALSE |
| robust_down | BP | GO:0086066 | atrial cardiac muscle cell to AV node cell communication | 2/1829 | 17/10880 | 0.806102814550607 | 0.98938732346422 | 0.913930459866037 | FLNA/RYR2 | 2 | FALSE | FALSE |
| robust_down | BP | GO:0090025 | regulation of monocyte chemotaxis | 2/1829 | 17/10880 | 0.806102814550607 | 0.98938732346422 | 0.913930459866037 | DUSP1/CREB3 | 2 | FALSE | FALSE |
| robust_down | BP | GO:1903020 | positive regulation of glycoprotein metabolic process | 2/1829 | 17/10880 | 0.806102814550607 | 0.98938732346422 | 0.913930459866037 | SOAT1/RAMP1 | 2 | FALSE | FALSE |
| robust_down | BP | GO:2001026 | regulation of endothelial cell chemotaxis | 2/1829 | 17/10880 | 0.806102814550607 | 0.98938732346422 | 0.913930459866037 | PRKD1/MET | 2 | FALSE | FALSE |
| robust_down | BP | GO:0006739 | NADP+ metabolic process | 5/1829 | 39/10880 | 0.808380228966215 | 0.98938732346422 | 0.913930459866037 | ACACB/FMO2/PRPS2/TALDO1/G6PD | 5 | FALSE | FALSE |
| robust_down | BP | GO:0010257 | NADH dehydrogenase complex assembly | 5/1829 | 39/10880 | 0.808380228966215 | 0.98938732346422 | 0.913930459866037 | MT-ND1/MT-ND2/NDUFAF2/TMEM70/MT-ND6 | 5 | FALSE | FALSE |
| robust_down | BP | GO:0032623 | interleukin-2 production | 5/1829 | 39/10880 | 0.808380228966215 | 0.98938732346422 | 0.913930459866037 | MALT1/ANXA1/ZFP36/EZR/SPTBN1 | 5 | FALSE | FALSE |
| robust_down | BP | GO:0032663 | regulation of interleukin-2 production | 5/1829 | 39/10880 | 0.808380228966215 | 0.98938732346422 | 0.913930459866037 | MALT1/ANXA1/ZFP36/EZR/SPTBN1 | 5 | FALSE | FALSE |

| set | ONTOLOGY | ID | Description | GeneRatio | BgRatio | pvalue | p.adjust | qvalue | geneID | Count | contains_NPPA | contains_NPPB |
|---|---|---|---|---|---|---|---|---|---|---|---|---|
| robust_down | BP | GO:0032981 | mitochondrial respiratory chain complex I assembly | 5/1829 | 39/10880 | 0.808380228966215 | 0.98938732346422 | 0.913930459866037 | MT-ND1/MT-ND2/NDUFAF2/TMEM70/MT-ND6 | 5 | FALSE | FALSE |
| robust_down | BP | GO:0044546 | NLRP3 inflammasome complex assembly | 5/1829 | 39/10880 | 0.808380228966215 | 0.98938732346422 | 0.913930459866037 | TLR4/KCNJ8/PRKD1/MAVS/CD36 | 5 | FALSE | FALSE |
| robust_down | BP | GO:0045778 | positive regulation of ossification | 5/1829 | 39/10880 | 0.808380228966215 | 0.98938732346422 | 0.913930459866037 | RXRA/BMP2/SMAD3/OSR1/FAM20C | 5 | FALSE | FALSE |
| robust_down | BP | GO:0060038 | cardiac muscle cell proliferation | 5/1829 | 39/10880 | 0.808380228966215 | 0.98938732346422 | 0.913930459866037 | SKI/TGFBR3/TGFBR1/PIM1/RBPJ | 5 | FALSE | FALSE |
| robust_down | BP | GO:0007528 | neuromuscular junction development | 6/1829 | 46/10880 | 0.808686424002024 | 0.98938732346422 | 0.913930459866037 | MUSK/DVL1/RAC1/LARGE1/KCNJ8/MYCBP2 | 6 | FALSE | FALSE |
| robust_down | BP | GO:0040014 | regulation of multicellular organism growth | 6/1829 | 46/10880 | 0.808686424002024 | 0.98938732346422 | 0.913930459866037 | PTCH1/CSF1/GPAT4/RAI1/EZR/SUV39H1 | 6 | FALSE | FALSE |
| robust_down | BP | GO:0031023 | microtubule organizing center organization | 18/1829 | 126/10880 | 0.809670074144157 | 0.98938732346422 | 0.913930459866037 | CNTLN/CDK5RAP2/NPM1/CEP250/CEP152/SIRT1/CDK2 | 18 | FALSE | FALSE |
| robust_down | BP | GO:0000075 | cell cycle checkpoint signaling | 20/1829 | 139/10880 | 0.80990209995011 | 0.98938732346422 | 0.913930459866037 | ZW10/RBBP8/RAD1/FOXO4/CDK5RAP2/DUSP1/FOXN3/[illegible] | 20 | FALSE | FALSE |
| robust_down | BP | GO:0045727 | positive regulation of translation | 20/1829 | 139/10880 | 0.80990209995011 | 0.98938732346422 | 0.913930459866037 | EIF2B5/NPM1/RPL5/BCL3/YTHDF1/EIF5AL1/RHEB/FXR2 | 20 | FALSE | FALSE |
| robust_down | BP | GO:0010770 | positive regulation of cell morphogenesis | 4/1829 | 32/10880 | 0.810379214644335 | 0.98938732346422 | 0.913930459866037 | PARP6/BAIAP2/ANKRD27/DBN1 | 4 | FALSE | FALSE |
| robust_down | BP | GO:0043029 | T cell homeostasis | 4/1829 | 32/10880 | 0.810379214644335 | 0.98938732346422 | 0.913930459866037 | TSC22D3/SPNS2/CHST3/NCKAP1L | 4 | FALSE | FALSE |
| robust_down | BP | GO:0045576 | mast cell activation | 4/1829 | 32/10880 | 0.810379214644335 | 0.98938732346422 | 0.913930459866037 | GATA2/PDPK1/VAMP8/NECTIN2 | 4 | FALSE | FALSE |
| robust_down | BP | GO:0051125 | regulation of actin nucleation | 4/1829 | 32/10880 | 0.810379214644335 | 0.98938732346422 | 0.913930459866037 | GSN/WASF2/CYFIP1/ARFIP2 | 4 | FALSE | FALSE |
| robust_down | BP | GO:0141161 | regulation of cAMP/PKA signal transduction | 4/1829 | 32/10880 | 0.810379214644335 | 0.98938732346422 | 0.913930459866037 | LPAR1/PDE1B/PDE4A/PRKAR2A | 4 | FALSE | FALSE |
| robust_down | BP | GO:0034198 | cellular response to amino acid starvation | 8/1829 | 60/10880 | 0.812842265951385 | 0.98938732346422 | 0.913930459866037 | ATF4/SZT2/MAP3K5/SEH1L/PRKD1/PIM1/EIF2AK4/ATF3 | 8 | FALSE | FALSE |
| robust_down | BP | GO:0051781 | positive regulation of cell division | 8/1829 | 60/10880 | 0.812842265951385 | 0.98938732346422 | 0.913930459866037 | PKP4/CAT/RAB11A/CSPP1/PRKCE/PDGFB/CHMP3/RHOA | 8 | FALSE | FALSE |
| robust_down | BP | GO:0070588 | calcium ion transmembrane transport | 28/1829 | 191/10880 | 0.814843030822546 | 0.98938732346422 | 0.913930459866037 | MCOLN1/CACNA1H/PPP3CA/ATP2A2/NGF/PKD2/PSEN1/ | 28 | FALSE | FALSE |
| robust_down | BP | GO:0046496 | nicotinamide nucleotide metabolic process | 21/1829 | 146/10880 | 0.815076010170009 | 0.98938732346422 | 0.913930459866037 | NUPR1/EP300/ACACB/ENO1/SLC25A13/FMO2/PRPS2/F[illegible] | 21 | FALSE | FALSE |
| robust_down | BP | GO:0045739 | positive regulation of DNA repair | 17/1829 | 120/10880 | 0.815133777731066 | 0.98938732346422 | 0.913930459866037 | EGFR/CREBBP/EPC1/RIF1/USP1/SIRT1/TRRAP/ACTB/M | 17 | FALSE | FALSE |
| robust_down | BP | GO:0071824 | protein-DNA complex organization | 23/1829 | 159/10880 | 0.815821712562818 | 0.98938732346422 | 0.913930459866037 | BRD2/TAF11/MED8/NPM1/NFKBIZ/THRA/RRN3/CHRAC1 | 23 | FALSE | FALSE |
| robust_down | BP | GO:0043271 | negative regulation of monoatomic ion transport | 9/1829 | 67/10880 | 0.815855764616665 | 0.98938732346422 | 0.913930459866037 | HES1/ATF4/PPP3CA/OSR1/FMR1/PRKCE/YWHAE/INPP5[illegible] | 9 | FALSE | FALSE |
| robust_down | BP | GO:0002715 | regulation of natural killer cell mediated immunity | 3/1829 | 25/10880 | 0.816579094002878 | 0.98938732346422 | 0.913930459866037 | ARRB2/SERPINB9/NECTIN2 | 3 | FALSE | FALSE |
| robust_down | BP | GO:0009081 | branched-chain amino acid metabolic process | 3/1829 | 25/10880 | 0.816579094002878 | 0.98938732346422 | 0.913930459866037 | MCRIP2/BCAT1/BCKDHB | 3 | FALSE | FALSE |
| robust_down | BP | GO:0010613 | positive regulation of cardiac muscle hypertrophy | 3/1829 | 25/10880 | 0.816579094002878 | 0.98938732346422 | 0.913930459866037 | PPP3CA/ARRB2/MEF2A | 3 | FALSE | FALSE |
| robust_down | BP | GO:0010664 | negative regulation of striated muscle cell apoptotic pro | 3/1829 | 25/10880 | 0.816579094002878 | 0.98938732346422 | 0.913930459866037 | NUPR1/NACA/PDPK1 | 3 | FALSE | FALSE |
| robust_down | BP | GO:0014742 | positive regulation of muscle hypertrophy | 3/1829 | 25/10880 | 0.816579094002878 | 0.98938732346422 | 0.913930459866037 | PPP3CA/ARRB2/MEF2A | 3 | FALSE | FALSE |
| robust_down | BP | GO:0016233 | telomere capping | 3/1829 | 25/10880 | 0.816579094002878 | 0.98938732346422 | 0.913930459866037 | CDK2/RAD50/TNKS2 | 3 | FALSE | FALSE |
| robust_down | BP | GO:0021591 | ventricular system development | 3/1829 | 25/10880 | 0.816579094002878 | 0.98938732346422 | 0.913930459866037 | TSKU/MECP2/CORO1C | 3 | FALSE | FALSE |
| robust_down | BP | GO:0032735 | positive regulation of interleukin-12 production | 3/1829 | 25/10880 | 0.816579094002878 | 0.98938732346422 | 0.913930459866037 | RELA/TLR4/CD36 | 3 | FALSE | FALSE |
| robust_down | BP | GO:0032814 | regulation of natural killer cell activation | 3/1829 | 25/10880 | 0.816579094002878 | 0.98938732346422 | 0.913930459866037 | AXL/IL15RA/TICAM1 | 3 | FALSE | FALSE |
| robust_down | BP | GO:0042269 | regulation of natural killer cell mediated cytotoxicity | 3/1829 | 25/10880 | 0.816579094002878 | 0.98938732346422 | 0.913930459866037 | ARRB2/SERPINB9/NECTIN2 | 3 | FALSE | FALSE |
| robust_down | BP | GO:0060147 | regulation of post-transcriptional gene silencing | 3/1829 | 25/10880 | 0.816579094002878 | 0.98938732346422 | 0.913930459866037 | RIPK1/ZFP36/FMR1 | 3 | FALSE | FALSE |
| robust_down | BP | GO:0140861 | DNA repair-dependent chromatin remodeling | 3/1829 | 25/10880 | 0.816579094002878 | 0.98938732346422 | 0.913930459866037 | KDM1A/SIRT1/TRRAP | 3 | FALSE | FALSE |
| robust_down | BP | GO:1902042 | negative regulation of extrinsic apoptotic signaling pat | 3/1829 | 25/10880 | 0.816579094002878 | 0.98938732346422 | 0.913930459866037 | ICAM1/RAF1/TMBIM1 | 3 | FALSE | FALSE |
| robust_down | BP | GO:1903241 | U2-type prespliceosome assembly | 3/1829 | 25/10880 | 0.816579094002878 | 0.98938732346422 | 0.913930459866037 | SF3B2/PHF5A/SF3B1 | 3 | FALSE | FALSE |
| robust_down | BP | GO:0007612 | learning | 13/1829 | 94/10880 | 0.81868039941035 | 0.98938732346422 | 0.913930459866037 | CLSTN2/PDE1B/YTHDF1/FOS/SLC1A1/TPBG/MECP2/CLN | 13 | FALSE | FALSE |
| robust_down | BP | GO:0043270 | positive regulation of monoatomic ion transport | 16/1829 | 114/10880 | 0.820954768526603 | 0.98938732346422 | 0.913930459866037 | PDGFRB/KCNIP2/WNK3/PPP3CA/CASK/TCAF1/PDPK1/C[illegible] | 16 | FALSE | FALSE |
| robust_down | BP | GO:0006284 | base-excision repair | 6/1829 | 47/10880 | 0.825035162465321 | 0.98938732346422 | 0.913930459866037 | WRN/POLE/LIG4/USP47/POLG/MBD4 | 6 | FALSE | FALSE |
| robust_down | BP | GO:0032418 | lysosome localization | 7/1829 | 54/10880 | 0.825605466451187 | 0.98938732346422 | 0.913930459866037 | GATA2/SYTL4/PDPK1/VAMP8/KLC2/NDEL1/SPAG9 | 7 | FALSE | FALSE |
| robust_down | BP | GO:0035249 | synaptic transmission, glutamatergic | 7/1829 | 54/10880 | 0.825605466451187 | 0.98938732346422 | 0.913930459866037 | NLGN2/UNC13B/NAPA/PSEN1/CCL2/KCNJ8/VPS54 | 7 | FALSE | FALSE |
| robust_down | BP | GO:0045123 | cellular extravasation | 7/1829 | 54/10880 | 0.825605466451187 | 0.98938732346422 | 0.913930459866037 | ICAM1/VCAM1/LYVE1/IL1R1/IL27RA/CCL2/BCR | 7 | FALSE | FALSE |
| robust_down | BP | GO:0001738 | morphogenesis of a polarized epithelium | 5/1829 | 40/10880 | 0.825985544264966 | 0.98938732346422 | 0.913930459866037 | LAMA5/DLG3/DLG5/ACTB/RHOA | 5 | FALSE | FALSE |
| robust_down | BP | GO:0003254 | regulation of membrane depolarization | 5/1829 | 40/10880 | 0.825985544264966 | 0.98938732346422 | 0.913930459866037 | DCN/RACK1/GOT1/HCN2/GPD1L | 5 | FALSE | FALSE |
| robust_down | BP | GO:0019320 | hexose catabolic process | 5/1829 | 40/10880 | 0.825985544264966 | 0.98938732346422 | 0.913930459866037 | ENO1/FUT1/FOXK2/FOXK1/GALK1 | 5 | FALSE | FALSE |
| robust_down | BP | GO:0038093 | Fc receptor signaling pathway | 5/1829 | 40/10880 | 0.825985544264966 | 0.98938732346422 | 0.913930459866037 | PRKCD/SOS1/YES1/PTK2/PRKCE | 5 | FALSE | FALSE |
| robust_down | BP | GO:0047496 | vesicle transport along microtubule | 5/1829 | 40/10880 | 0.825985544264966 | 0.98938732346422 | 0.913930459866037 | SYBU/AP3S2/KIF16B/NDEL1/HTT | 5 | FALSE | FALSE |
| robust_down | BP | GO:1902041 | regulation of extrinsic apoptotic signaling pathway via | 5/1829 | 40/10880 | 0.825985544264966 | 0.98938732346422 | 0.913930459866037 | ICAM1/MADD/RAF1/TMBIM1/ATF3 | 5 | FALSE | FALSE |
| robust_down | BP | GO:1990089 | response to nerve growth factor | 5/1829 | 40/10880 | 0.825985544264966 | 0.98938732346422 | 0.913930459866037 | HES1/NGF/FOXO3/CD2AP/RAPGEF1 | 5 | FALSE | FALSE |
| robust_down | BP | GO:1990090 | cellular response to nerve growth factor stimulus | 5/1829 | 40/10880 | 0.825985544264966 | 0.98938732346422 | 0.913930459866037 | HES1/NGF/FOXO3/CD2AP/RAPGEF1 | 5 | FALSE | FALSE |
| robust_down | BP | GO:0046620 | regulation of organ growth | 9/1829 | 68/10880 | 0.82931256554293 | 0.98938732346422 | 0.913930459866037 | ACACB/TGFBR3/MYH6/GSK3A/G6PD/TGFBR1/PIM1/WW | 9 | FALSE | FALSE |
| robust_down | BP | GO:0000460 | maturation of 5.8S rRNA | 4/1829 | 33/10880 | 0.829431768954372 | 0.98938732346422 | 0.913930459866037 | FTSJ3/RCL1/WDR12/RRS1 | 4 | FALSE | FALSE |
| robust_down | BP | GO:0003044 | regulation of systemic arterial blood pressure mediated | 4/1829 | 33/10880 | 0.829431768954372 | 0.98938732346422 | 0.913930459866037 | AGTR1/ECE1/ATP6AP2/RHOA | 4 | FALSE | FALSE |
| robust_down | BP | GO:0008053 | mitochondrial fusion | 4/1829 | 33/10880 | 0.829431768954372 | 0.98938732346422 | 0.913930459866037 | PID1/VAT1/MIEF1/BNIP3 | 4 | FALSE | FALSE |
| robust_down | BP | GO:0014003 | oligodendrocyte development | 4/1829 | 33/10880 | 0.829431768954372 | 0.98938732346422 | 0.913930459866037 | LPAR1/TPPP/EIF2B5/CD9 | 4 | FALSE | FALSE |
| robust_down | BP | GO:0032438 | melanosome organization | 4/1829 | 33/10880 | 0.829431768954372 | 0.98938732346422 | 0.913930459866037 | AP3S2/LYST/RAB32/HPS1 | 4 | FALSE | FALSE |
| robust_down | BP | GO:0046622 | positive regulation of organ growth | 4/1829 | 33/10880 | 0.829431768954372 | 0.98938732346422 | 0.913930459866037 | ACACB/TGFBR3/PIM1/RBPJ | 4 | FALSE | FALSE |
| robust_down | BP | GO:0097106 | postsynaptic density organization | 4/1829 | 33/10880 | 0.829431768954372 | 0.98938732346422 | 0.913930459866037 | NLGN2/PTPRS/CBLN1/GIT1 | 4 | FALSE | FALSE |
| robust_down | BP | GO:0001562 | response to protozoan | 2/1829 | 18/10880 | 0.831384907806715 | 0.98938732346422 | 0.913930459866037 | BCL3/LYST | 2 | FALSE | FALSE |
| robust_down | BP | GO:0001916 | positive regulation of T cell mediated cytotoxicity | 2/1829 | 18/10880 | 0.831384907806715 | 0.98938732346422 | 0.913930459866037 | AZGP1/NECTIN2 | 2 | FALSE | FALSE |
| robust_down | BP | GO:0002053 | positive regulation of mesenchymal cell proliferation | 2/1829 | 18/10880 | 0.831384907806715 | 0.98938732346422 | 0.913930459866037 | IRS2/TGFBR2 | 2 | FALSE | FALSE |
| robust_down | BP | GO:0010224 | response to UV-B | 2/1829 | 18/10880 | 0.831384907806715 | 0.98938732346422 | 0.913930459866037 | RELA/HYAL2 | 2 | FALSE | FALSE |
| robust_down | BP | GO:0019430 | removal of superoxide radicals | 2/1829 | 18/10880 | 0.831384907806715 | 0.98938732346422 | 0.913930459866037 | FBLN5/CD36 | 2 | FALSE | FALSE |

| set | ONTOLOGY | ID | Description | GeneRatio | BgRatio | pvalue | p.adjust | qvalue | geneID | Count | contains_NPPA | contains_NPPB |
|---|---|---|---|---|---|---|---|---|---|---|---|---|
| robust_down | BP | GO:0021697 | cerebellar cortex formation | 2/1829 | 18/10880 | 0.831384907806715 | 0.98938732346422 | 0.913930459866037 | RORA/CBLN1 | 2 | FALSE | FALSE |
| robust_down | BP | GO:0030194 | positive regulation of blood coagulation | 2/1829 | 18/10880 | 0.831384907806715 | 0.98938732346422 | 0.913930459866037 | THBD/CD36 | 2 | FALSE | FALSE |
| robust_down | BP | GO:0035278 | miRNA-mediated gene silencing by inhibition of translat | 2/1829 | 18/10880 | 0.831384907806715 | 0.98938732346422 | 0.913930459866037 | ZFP36/EIF4E2 | 2 | FALSE | FALSE |
| robust_down | BP | GO:0043302 | positive regulation of leukocyte degranulation | 2/1829 | 18/10880 | 0.831384907806715 | 0.98938732346422 | 0.913930459866037 | GATA2/VAMP8 | 2 | FALSE | FALSE |
| robust_down | BP | GO:0050926 | regulation of positive chemotaxis | 2/1829 | 18/10880 | 0.831384907806715 | 0.98938732346422 | 0.913930459866037 | SMAD3/CREB3 | 2 | FALSE | FALSE |
| robust_down | BP | GO:0051450 | myoblast proliferation | 2/1829 | 18/10880 | 0.831384907806715 | 0.98938732346422 | 0.913930459866037 | FOS/ATOH8 | 2 | FALSE | FALSE |
| robust_down | BP | GO:0051954 | positive regulation of amine transport | 2/1829 | 18/10880 | 0.831384907806715 | 0.98938732346422 | 0.913930459866037 | PSEN1/KCNB1 | 2 | FALSE | FALSE |
| robust_down | BP | GO:0071450 | cellular response to oxygen radical | 2/1829 | 18/10880 | 0.831384907806715 | 0.98938732346422 | 0.913930459866037 | FBLN5/CD36 | 2 | FALSE | FALSE |
| robust_down | BP | GO:0071451 | cellular response to superoxide | 2/1829 | 18/10880 | 0.831384907806715 | 0.98938732346422 | 0.913930459866037 | FBLN5/CD36 | 2 | FALSE | FALSE |
| robust_down | BP | GO:0097284 | hepatocyte apoptotic process | 2/1829 | 18/10880 | 0.831384907806715 | 0.98938732346422 | 0.913930459866037 | GSN/KRT8 | 2 | FALSE | FALSE |
| robust_down | BP | GO:1900048 | positive regulation of hemostasis | 2/1829 | 18/10880 | 0.831384907806715 | 0.98938732346422 | 0.913930459866037 | THBD/CD36 | 2 | FALSE | FALSE |
| robust_down | BP | GO:1901381 | positive regulation of potassium ion transmembrane tra | 2/1829 | 18/10880 | 0.831384907806715 | 0.98938732346422 | 0.913930459866037 | KCNIP2/FLNA | 2 | FALSE | FALSE |
| robust_down | BP | GO:2000191 | regulation of fatty acid transport | 2/1829 | 18/10880 | 0.831384907806715 | 0.98938732346422 | 0.913930459866037 | IRS2/ACSL1 | 2 | FALSE | FALSE |
| robust_down | BP | GO:0022411 | cellular component disassembly | 57/1829 | 377/10880 | 0.832241288996039 | 0.98938732346422 | 0.913930459866037 | GSN/TIMP3/MMP2/RACK1/EPS8/ADAMTS5/TOM1/STX5 | 57 | FALSE | FALSE |
| robust_down | BP | GO:0002688 | regulation of leukocyte chemotaxis | 11/1829 | 82/10880 | 0.834763657576931 | 0.98938732346422 | 0.913930459866037 | CSF1/RAC1/DUSP1/DPP4/CREB3/C3AR1/PTK2/CMKLR1/ | 11 | FALSE | FALSE |
| robust_down | BP | GO:0006487 | protein N-linked glycosylation | 11/1829 | 82/10880 | 0.834763657576931 | 0.98938732346422 | 0.913930459866037 | MGAT1/ALG12/MAN1A1/MPDU1/GFPT2/ALG5/MAN2A[illegible] | 11 | FALSE | FALSE |
| robust_down | BP | GO:0018108 | peptidyl-tyrosine phosphorylation | 11/1829 | 82/10880 | 0.834763657576931 | 0.98938732346422 | 0.913930459866037 | GPRC5A/EGFR/HES1/PDGFRB/PDGFRA/ZFYVE28/ABL2/E | 11 | FALSE | FALSE |
| robust_down | BP | GO:0002279 | mast cell activation involved in immune response | 3/1829 | 26/10880 | 0.837259198522475 | 0.98938732346422 | 0.913930459866037 | GATA2/PDPK1/VAMP8 | 3 | FALSE | FALSE |
| robust_down | BP | GO:0002474 | antigen processing and presentation of peptide antigen [illegible] | 3/1829 | 26/10880 | 0.837259198522475 | 0.98938732346422 | 0.913930459866037 | AZGP1/PDIA3/MPEG1 | 3 | FALSE | FALSE |
| robust_down | BP | GO:0002861 | regulation of inflammatory response to antigenic stimul | 3/1829 | 26/10880 | 0.837259198522475 | 0.98938732346422 | 0.913930459866037 | C3/FURIN/YES1 | 3 | FALSE | FALSE |
| robust_down | BP | GO:0006007 | glucose catabolic process | 3/1829 | 26/10880 | 0.837259198522475 | 0.98938732346422 | 0.913930459866037 | ENO1/FOXK2/FOXK1 | 3 | FALSE | FALSE |
| robust_down | BP | GO:0014075 | response to amine | 3/1829 | 26/10880 | 0.837259198522475 | 0.98938732346422 | 0.913930459866037 | PDE1B/SLC1A1/NR4A2 | 3 | FALSE | FALSE |
| robust_down | BP | GO:0034143 | regulation of toll-like receptor 4 signaling pathway | 3/1829 | 26/10880 | 0.837259198522475 | 0.98938732346422 | 0.913930459866037 | NR1D1/CD14/TLR4 | 3 | FALSE | FALSE |
| robust_down | BP | GO:0042417 | dopamine metabolic process | 3/1829 | 26/10880 | 0.837259198522475 | 0.98938732346422 | 0.913930459866037 | PDE1B/SLC1A1/NR4A2 | 3 | FALSE | FALSE |
| robust_down | BP | GO:0071312 | cellular response to alkaloid | 3/1829 | 26/10880 | 0.837259198522475 | 0.98938732346422 | 0.913930459866037 | SLC1A1/ABCB1/RYR2 | 3 | FALSE | FALSE |
| robust_down | BP | GO:0071425 | hematopoietic stem cell proliferation | 3/1829 | 26/10880 | 0.837259198522475 | 0.98938732346422 | 0.913930459866037 | XRCC5/ARIH2/PIM1 | 3 | FALSE | FALSE |
| robust_down | BP | GO:0090075 | relaxation of muscle | 3/1829 | 26/10880 | 0.837259198522475 | 0.98938732346422 | 0.913930459866037 | GSN/ATP2A2/ATP1A1 | 3 | FALSE | FALSE |
| robust_down | BP | GO:0099625 | ventricular cardiac muscle cell membrane repolarization | 3/1829 | 26/10880 | 0.837259198522475 | 0.98938732346422 | 0.913930459866037 | AKAP9/KCNJ8/KCND3 | 3 | FALSE | FALSE |
| robust_down | BP | GO:1902742 | apoptotic process involved in development | 3/1829 | 26/10880 | 0.837259198522475 | 0.98938732346422 | 0.913930459866037 | TNFRSF1B/ZPR1/TNFRSF1A | 3 | FALSE | FALSE |
| robust_down | BP | GO:2000108 | positive regulation of leukocyte apoptotic process | 3/1829 | 26/10880 | 0.837259198522475 | 0.98938732346422 | 0.913930459866037 | ANXA1/SIRT1/PIK3CB | 3 | FALSE | FALSE |
| robust_down | BP | GO:0061351 | neural precursor cell proliferation | 15/1829 | 109/10880 | 0.837539140581356 | 0.98938732346422 | 0.913930459866037 | GATA2/KDM1A/LIMS2/DAGLA/DBN1/FOXO1/SOX5/FOX | 15 | FALSE | FALSE |
| robust_down | BP | GO:0006417 | regulation of translation | 50/1829 | 334/10880 | 0.838400162325946 | 0.98938732346422 | 0.913930459866037 | ZNF385A/RACK1/ILF3/CYFIP1/EIF4EBP2/ATF4/ALKBH3 | 50 | FALSE | FALSE |
| robust_down | BP | GO:0006936 | muscle contraction | 38/1829 | 258/10880 | 0.838751497804629 | 0.98938732346422 | 0.913930459866037 | GSN/JUP/ADA/ENO1/KCNIP2/CACNA1H/SCN3A/AKAP9/ | 38 | FALSE | FALSE |
| robust_down | BP | GO:0010803 | regulation of tumor necrosis factor-mediated signaling | 7/1829 | 55/10880 | 0.839880660718552 | 0.98938732346422 | 0.913930459866037 | RIPK1/ULK1/SPATA2/NRDC/TANK/TNFRSF1A/ADAM17 | 7 | FALSE | FALSE |
| robust_down | BP | GO:0032968 | positive regulation of transcription elongation by RNA p | 7/1829 | 55/10880 | 0.839880660718552 | 0.98938732346422 | 0.913930459866037 | CDK13/MED8/PWWP2B/TOX4/ELL/BRD4/SUPT6H | 7 | FALSE | FALSE |
| robust_down | BP | GO:0048525 | negative regulation of viral process | 7/1829 | 55/10880 | 0.839880660718552 | 0.98938732346422 | 0.913930459866037 | ILF3/IFITM2/ZFP36/INPP5K/HEXIM1/PPIA/MAVS | 7 | FALSE | FALSE |
| robust_down | BP | GO:0001910 | regulation of leukocyte mediated cytotoxicity | 6/1829 | 48/10880 | 0.840251455443682 | 0.98938732346422 | 0.913930459866037 | ICAM1/AZGP1/ARRB2/SERPINB9/NECTIN2/NCKAP1L | 6 | FALSE | FALSE |
| robust_down | BP | GO:0030593 | neutrophil chemotaxis | 6/1829 | 48/10880 | 0.840251455443682 | 0.98938732346422 | 0.913930459866037 | RAC1/DPP4/C3AR1/PPIA/SRP54/NCKAP1L | 6 | FALSE | FALSE |
| robust_down | BP | GO:0045744 | negative regulation of G protein-coupled receptor signa | 6/1829 | 48/10880 | 0.840251455443682 | 0.98938732346422 | 0.913930459866037 | PALM/RPH3AL/ADA/PPP3CA/ARRB2/MET | 6 | FALSE | FALSE |
| robust_down | BP | GO:2000177 | regulation of neural precursor cell proliferation | 8/1829 | 62/10880 | 0.840578714569889 | 0.98938732346422 | 0.913930459866037 | GATA2/KDM1A/LIMS2/FOXO1/FOXO3/FLNA/RHOA/ADG | 8 | FALSE | FALSE |
| robust_down | BP | GO:0003279 | cardiac septum development | 13/1829 | 96/10880 | 0.840962785796494 | 0.98938732346422 | 0.913930459866037 | HES1/MAML1/TGFBR3/RARA/TBX3/TGFBR2/ENG/SMAD | 13 | FALSE | FALSE |
| robust_down | BP | GO:0002291 | T cell activation via T cell receptor contact with antige | 1/1829 | 10/10880 | 0.841396239394016 | 0.98938732346422 | 0.913930459866037 | ICAM1 | 1 | FALSE | FALSE |
| robust_down | BP | GO:0002468 | dendritic cell antigen processing and presentation | 1/1829 | 10/10880 | 0.841396239394016 | 0.98938732346422 | 0.913930459866037 | MPEG1 | 1 | FALSE | FALSE |
| robust_down | BP | GO:0002830 | positive regulation of type 2 immune response | 1/1829 | 10/10880 | 0.841396239394016 | 0.98938732346422 | 0.913930459866037 | RARA | 1 | FALSE | FALSE |
| robust_down | BP | GO:0002836 | positive regulation of response to tumor cell | 1/1829 | 10/10880 | 0.841396239394016 | 0.98938732346422 | 0.913930459866037 | NECTIN2 | 1 | FALSE | FALSE |
| robust_down | BP | GO:0002839 | positive regulation of immune response to tumor cell | 1/1829 | 10/10880 | 0.841396239394016 | 0.98938732346422 | 0.913930459866037 | NECTIN2 | 1 | FALSE | FALSE |
| robust_down | BP | GO:0006004 | fucose metabolic process | 1/1829 | 10/10880 | 0.841396239394016 | 0.98938732346422 | 0.913930459866037 | FUT1 | 1 | FALSE | FALSE |
| robust_down | BP | GO:0006188 | IMP biosynthetic process | 1/1829 | 10/10880 | 0.841396239394016 | 0.98938732346422 | 0.913930459866037 | ATIC | 1 | FALSE | FALSE |
| robust_down | BP | GO:0006241 | CTP biosynthetic process | 1/1829 | 10/10880 | 0.841396239394016 | 0.98938732346422 | 0.913930459866037 | UCK1 | 1 | FALSE | FALSE |
| robust_down | BP | GO:0006590 | thyroid hormone generation | 1/1829 | 10/10880 | 0.841396239394016 | 0.98938732346422 | 0.913930459866037 | TPO | 1 | FALSE | FALSE |
| robust_down | BP | GO:0007271 | synaptic transmission, cholinergic | 1/1829 | 10/10880 | 0.841396239394016 | 0.98938732346422 | 0.913930459866037 | LAMA2 | 1 | FALSE | FALSE |
| robust_down | BP | GO:0007406 | negative regulation of neuroblast proliferation | 1/1829 | 10/10880 | 0.841396239394016 | 0.98938732346422 | 0.913930459866037 | GATA2 | 1 | FALSE | FALSE |
| robust_down | BP | GO:0007530 | sex determination | 1/1829 | 10/10880 | 0.841396239394016 | 0.98938732346422 | 0.913930459866037 | MAP3K4 | 1 | FALSE | FALSE |
| robust_down | BP | GO:0009170 | purine deoxyribonucleoside monophosphate metabolic | 1/1829 | 10/10880 | 0.841396239394016 | 0.98938732346422 | 0.913930459866037 | ADA | 1 | FALSE | FALSE |
| robust_down | BP | GO:0015812 | gamma-aminobutyric acid transport | 1/1829 | 10/10880 | 0.841396239394016 | 0.98938732346422 | 0.913930459866037 | BEST1 | 1 | FALSE | FALSE |
| robust_down | BP | GO:0015846 | polyamine transport | 1/1829 | 10/10880 | 0.841396239394016 | 0.98938732346422 | 0.913930459866037 | SLC22A3 | 1 | FALSE | FALSE |
| robust_down | BP | GO:0016185 | synaptic vesicle budding from presynaptic endocytic z | 1/1829 | 10/10880 | 0.841396239394016 | 0.98938732346422 | 0.913930459866037 | AP3S2 | 1 | FALSE | FALSE |
| robust_down | BP | GO:0019673 | GDP-mannose metabolic process | 1/1829 | 10/10880 | 0.841396239394016 | 0.98938732346422 | 0.913930459866037 | SLC35C1 | 1 | FALSE | FALSE |
| robust_down | BP | GO:0021694 | cerebellar Purkinje cell layer formation | 1/1829 | 10/10880 | 0.841396239394016 | 0.98938732346422 | 0.913930459866037 | RORA | 1 | FALSE | FALSE |
| robust_down | BP | GO:0021702 | cerebellar Purkinje cell differentiation | 1/1829 | 10/10880 | 0.841396239394016 | 0.98938732346422 | 0.913930459866037 | RORA | 1 | FALSE | FALSE |
| robust_down | BP | GO:0031125 | rRNA 3'-end processing | 1/1829 | 10/10880 | 0.841396239394016 | 0.98938732346422 | 0.913930459866037 | REXO1 | 1 | FALSE | FALSE |
| robust_down | BP | GO:0031848 | protection from non-homologous end joining at telomer | 1/1829 | 10/10880 | 0.841396239394016 | 0.98938732346422 | 0.913930459866037 | CDK2 | 1 | FALSE | FALSE |

| set | ONTOLOGY | ID | Description | GeneRatio | BgRatio | pvalue | p.adjust | qvalue | geneID | Count | contains_NPPA | contains_NPPB |
|---|---|---|---|---|---|---|---|---|---|---|---|---|
| robust_down | BP | GO:0032092 | positive regulation of protein binding | 1/1829 | 10/10880 | 0.841396239394016 | 0.98938732346422 | 0.913930459866037 | AKTIP | 1 | FALSE | FALSE |
| robust_down | BP | GO:0032354 | response to follicle-stimulating hormone | 1/1829 | 10/10880 | 0.841396239394016 | 0.98938732346422 | 0.913930459866037 | TGFBR3 | 1 | FALSE | FALSE |
| robust_down | BP | GO:0032736 | positive regulation of interleukin-13 production | 1/1829 | 10/10880 | 0.841396239394016 | 0.98938732346422 | 0.913930459866037 | RARA | 1 | FALSE | FALSE |
| robust_down | BP | GO:0033003 | regulation of mast cell activation | 1/1829 | 10/10880 | 0.841396239394016 | 0.98938732346422 | 0.913930459866037 | NECTIN2 | 1 | FALSE | FALSE |
| robust_down | BP | GO:0033148 | positive regulation of intracellular estrogen receptor si | 1/1829 | 10/10880 | 0.841396239394016 | 0.98938732346422 | 0.913930459866037 | KMT2D | 1 | FALSE | FALSE |
| robust_down | BP | GO:0035812 | renal sodium excretion | 1/1829 | 10/10880 | 0.841396239394016 | 0.98938732346422 | 0.913930459866037 | AGTR1 | 1 | FALSE | FALSE |
| robust_down | BP | GO:0035865 | cellular response to potassium ion | 1/1829 | 10/10880 | 0.841396239394016 | 0.98938732346422 | 0.913930459866037 | CACNA1H | 1 | FALSE | FALSE |
| robust_down | BP | GO:0036462 | TRAIL-activated apoptotic signaling pathway | 1/1829 | 10/10880 | 0.841396239394016 | 0.98938732346422 | 0.913930459866037 | ATF3 | 1 | FALSE | FALSE |
| robust_down | BP | GO:0042415 | norepinephrine metabolic process | 1/1829 | 10/10880 | 0.841396239394016 | 0.98938732346422 | 0.913930459866037 | EPAS1 | 1 | FALSE | FALSE |
| robust_down | BP | GO:0042451 | purine nucleoside biosynthetic process | 1/1829 | 10/10880 | 0.841396239394016 | 0.98938732346422 | 0.913930459866037 | ADA | 1 | FALSE | FALSE |
| robust_down | BP | GO:0042455 | ribonucleoside biosynthetic process | 1/1829 | 10/10880 | 0.841396239394016 | 0.98938732346422 | 0.913930459866037 | ADA | 1 | FALSE | FALSE |
| robust_down | BP | GO:0045136 | development of secondary sexual characteristics | 1/1829 | 10/10880 | 0.841396239394016 | 0.98938732346422 | 0.913930459866037 | AREG | 1 | FALSE | FALSE |
| robust_down | BP | GO:0045721 | negative regulation of gluconeogenesis | 1/1829 | 10/10880 | 0.841396239394016 | 0.98938732346422 | 0.913930459866037 | EP300 | 1 | FALSE | FALSE |
| robust_down | BP | GO:0045779 | negative regulation of bone resorption | 1/1829 | 10/10880 | 0.841396239394016 | 0.98938732346422 | 0.913930459866037 | CD38 | 1 | FALSE | FALSE |
| robust_down | BP | GO:0046129 | purine ribonucleoside biosynthetic process | 1/1829 | 10/10880 | 0.841396239394016 | 0.98938732346422 | 0.913930459866037 | ADA | 1 | FALSE | FALSE |
| robust_down | BP | GO:0046500 | S-adenosylmethionine metabolic process | 1/1829 | 10/10880 | 0.841396239394016 | 0.98938732346422 | 0.913930459866037 | MTHFR | 1 | FALSE | FALSE |
| robust_down | BP | GO:0048172 | regulation of short-term neuronal synaptic plasticity | 1/1829 | 10/10880 | 0.841396239394016 | 0.98938732346422 | 0.913930459866037 | SHISA6 | 1 | FALSE | FALSE |
| robust_down | BP | GO:0048291 | isotype switching to IgG isotypes | 1/1829 | 10/10880 | 0.841396239394016 | 0.98938732346422 | 0.913930459866037 | IL27RA | 1 | FALSE | FALSE |
| robust_down | BP | GO:0050812 | regulation of acyl-CoA biosynthetic process | 1/1829 | 10/10880 | 0.841396239394016 | 0.98938732346422 | 0.913930459866037 | TPK1 | 1 | FALSE | FALSE |
| robust_down | BP | GO:0051469 | vesicle fusion with vacuole | 1/1829 | 10/10880 | 0.841396239394016 | 0.98938732346422 | 0.913930459866037 | CHMP3 | 1 | FALSE | FALSE |
| robust_down | BP | GO:0051797 | regulation of hair follicle development | 1/1829 | 10/10880 | 0.841396239394016 | 0.98938732346422 | 0.913930459866037 | SMAD4 | 1 | FALSE | FALSE |
| robust_down | BP | GO:0055064 | chloride ion homeostasis | 1/1829 | 10/10880 | 0.841396239394016 | 0.98938732346422 | 0.913930459866037 | SLC12A7 | 1 | FALSE | FALSE |
| robust_down | BP | GO:0060330 | regulation of response to type II interferon | 1/1829 | 10/10880 | 0.841396239394016 | 0.98938732346422 | 0.913930459866037 | PPARG | 1 | FALSE | FALSE |
| robust_down | BP | GO:0060334 | regulation of type II interferon-mediated signaling path | 1/1829 | 10/10880 | 0.841396239394016 | 0.98938732346422 | 0.913930459866037 | PPARG | 1 | FALSE | FALSE |
| robust_down | BP | GO:0061763 | multivesicular body-lysosome fusion | 1/1829 | 10/10880 | 0.841396239394016 | 0.98938732346422 | 0.913930459866037 | CHMP3 | 1 | FALSE | FALSE |
| robust_down | BP | GO:0070193 | synaptonemal complex organization | 1/1829 | 10/10880 | 0.841396239394016 | 0.98938732346422 | 0.913930459866037 | BAG6 | 1 | FALSE | FALSE |
| robust_down | BP | GO:0070341 | fat cell proliferation | 1/1829 | 10/10880 | 0.841396239394016 | 0.98938732346422 | 0.913930459866037 | PID1 | 1 | FALSE | FALSE |
| robust_down | BP | GO:0070486 | leukocyte aggregation | 1/1829 | 10/10880 | 0.841396239394016 | 0.98938732346422 | 0.913930459866037 | HAS2 | 1 | FALSE | FALSE |
| robust_down | BP | GO:0070593 | dendrite self-avoidance | 1/1829 | 10/10880 | 0.841396239394016 | 0.98938732346422 | 0.913930459866037 | EMB | 1 | FALSE | FALSE |
| robust_down | BP | GO:0070900 | mitochondrial tRNA modification | 1/1829 | 10/10880 | 0.841396239394016 | 0.98938732346422 | 0.913930459866037 | MTO1 | 1 | FALSE | FALSE |
| robust_down | BP | GO:0071236 | cellular response to antibiotic | 1/1829 | 10/10880 | 0.841396239394016 | 0.98938732346422 | 0.913930459866037 | ABCB1 | 1 | FALSE | FALSE |
| robust_down | BP | GO:0071362 | cellular response to ether | 1/1829 | 10/10880 | 0.841396239394016 | 0.98938732346422 | 0.913930459866037 | ZC3H12A | 1 | FALSE | FALSE |
| robust_down | BP | GO:0071472 | cellular response to salt stress | 1/1829 | 10/10880 | 0.841396239394016 | 0.98938732346422 | 0.913930459866037 | ABCB1 | 1 | FALSE | FALSE |
| robust_down | BP | GO:0071872 | cellular response to epinephrine stimulus | 1/1829 | 10/10880 | 0.841396239394016 | 0.98938732346422 | 0.913930459866037 | RYR2 | 1 | FALSE | FALSE |
| robust_down | BP | GO:0086100 | endothelin receptor signaling pathway | 1/1829 | 10/10880 | 0.841396239394016 | 0.98938732346422 | 0.913930459866037 | GNA11 | 1 | FALSE | FALSE |
| robust_down | BP | GO:0090161 | Golgi ribbon formation | 1/1829 | 10/10880 | 0.841396239394016 | 0.98938732346422 | 0.913930459866037 | OPTN | 1 | FALSE | FALSE |
| robust_down | BP | GO:0090189 | regulation of branching involved in ureteric bud morpho | 1/1829 | 10/10880 | 0.841396239394016 | 0.98938732346422 | 0.913930459866037 | LGR4 | 1 | FALSE | FALSE |
| robust_down | BP | GO:0097048 | dendritic cell apoptotic process | 1/1829 | 10/10880 | 0.841396239394016 | 0.98938732346422 | 0.913930459866037 | AXL | 1 | FALSE | FALSE |
| robust_down | BP | GO:0110095 | cellular detoxification of aldehyde | 1/1829 | 10/10880 | 0.841396239394016 | 0.98938732346422 | 0.913930459866037 | RDH11 | 1 | FALSE | FALSE |
| robust_down | BP | GO:0120182 | regulation of focal adhesion disassembly | 1/1829 | 10/10880 | 0.841396239394016 | 0.98938732346422 | 0.913930459866037 | RHOU | 1 | FALSE | FALSE |
| robust_down | BP | GO:0141005 | transposable element silencing by heterochromatin for | 1/1829 | 10/10880 | 0.841396239394016 | 0.98938732346422 | 0.913930459866037 | TDRD9 | 1 | FALSE | FALSE |
| robust_down | BP | GO:1901334 | lactone metabolic process | 1/1829 | 10/10880 | 0.841396239394016 | 0.98938732346422 | 0.913930459866037 | SLC2A3 | 1 | FALSE | FALSE |
| robust_down | BP | GO:1901569 | fatty acid derivative catabolic process | 1/1829 | 10/10880 | 0.841396239394016 | 0.98938732346422 | 0.913930459866037 | FITM2 | 1 | FALSE | FALSE |
| robust_down | BP | GO:1901741 | positive regulation of myoblast fusion | 1/1829 | 10/10880 | 0.841396239394016 | 0.98938732346422 | 0.913930459866037 | EHD2 | 1 | FALSE | FALSE |
| robust_down | BP | GO:1902043 | positive regulation of extrinsic apoptotic signaling pat | 1/1829 | 10/10880 | 0.841396239394016 | 0.98938732346422 | 0.913930459866037 | ATF3 | 1 | FALSE | FALSE |
| robust_down | BP | GO:1902965 | regulation of protein localization to early endosome | 1/1829 | 10/10880 | 0.841396239394016 | 0.98938732346422 | 0.913930459866037 | EZR | 1 | FALSE | FALSE |
| robust_down | BP | GO:1902966 | positive regulation of protein localization to early endo | 1/1829 | 10/10880 | 0.841396239394016 | 0.98938732346422 | 0.913930459866037 | EZR | 1 | FALSE | FALSE |
| robust_down | BP | GO:1903332 | regulation of protein folding | 1/1829 | 10/10880 | 0.841396239394016 | 0.98938732346422 | 0.913930459866037 | PDCD5 | 1 | FALSE | FALSE |
| robust_down | BP | GO:1903490 | positive regulation of mitotic cytokinesis | 1/1829 | 10/10880 | 0.841396239394016 | 0.98938732346422 | 0.913930459866037 | RAB11A | 1 | FALSE | FALSE |
| robust_down | BP | GO:1904350 | regulation of protein catabolic process in the vacuole | 1/1829 | 10/10880 | 0.841396239394016 | 0.98938732346422 | 0.913930459866037 | LDLR | 1 | FALSE | FALSE |
| robust_down | BP | GO:1904896 | ESCRT complex disassembly | 1/1829 | 10/10880 | 0.841396239394016 | 0.98938732346422 | 0.913930459866037 | IST1 | 1 | FALSE | FALSE |
| robust_down | BP | GO:1904903 | ESCRT III complex disassembly | 1/1829 | 10/10880 | 0.841396239394016 | 0.98938732346422 | 0.913930459866037 | IST1 | 1 | FALSE | FALSE |
| robust_down | BP | GO:2000095 | regulation of Wnt signaling pathway, planar cell polarit | 1/1829 | 10/10880 | 0.841396239394016 | 0.98938732346422 | 0.913930459866037 | ZNRF3 | 1 | FALSE | FALSE |
| robust_down | BP | GO:2000668 | regulation of dendritic cell apoptotic process | 1/1829 | 10/10880 | 0.841396239394016 | 0.98938732346422 | 0.913930459866037 | AXL | 1 | FALSE | FALSE |
| robust_down | BP | GO:2000846 | regulation of corticosteroid hormone secretion | 1/1829 | 10/10880 | 0.841396239394016 | 0.98938732346422 | 0.913930459866037 | AGTR1 | 1 | FALSE | FALSE |
| robust_down | BP | GO:0002707 | negative regulation of lymphocyte mediated immunity | 5/1829 | 41/10880 | 0.842255483044541 | 0.98938732346422 | 0.913930459866037 | ARRB2/SERPINB9/NECTIN2/BCL6/NCKAP1L | 5 | FALSE | FALSE |
| robust_down | BP | GO:0032790 | ribosome disassembly | 5/1829 | 41/10880 | 0.842255483044541 | 0.98938732346422 | 0.913930459866037 | RACK1/MTIF3/MRRF/PELO/EIF4E2 | 5 | FALSE | FALSE |
| robust_down | BP | GO:0051403 | stress-activated MAPK cascade | 5/1829 | 41/10880 | 0.842255483044541 | 0.98938732346422 | 0.913930459866037 | FOXO1/MAP3K5/CD2AP/TLR4/PPIA | 5 | FALSE | FALSE |
| robust_down | BP | GO:0060135 | maternal process involved in female pregnancy | 5/1829 | 41/10880 | 0.842255483044541 | 0.98938732346422 | 0.913930459866037 | DSG2/JUNB/DEDD/ASH1L/ITGA3 | 5 | FALSE | FALSE |
| robust_down | BP | GO:0098586 | cellular response to virus | 5/1829 | 41/10880 | 0.842255483044541 | 0.98938732346422 | 0.913930459866037 | ZC3H12A/SMAD3/FMR1/RRP1B/EIF5A | 5 | FALSE | FALSE |
| robust_down | BP | GO:0003018 | vascular process in circulatory system | 27/1829 | 188/10880 | 0.842543592102223 | 0.98938732346422 | 0.913930459866037 | MMP2/CTNNBIP1/SLC5A6/AKAP12/TEK/SLC27A4/SLC1A | 27 | FALSE | FALSE |
| robust_down | BP | GO:0017148 | negative regulation of translation | 19/1829 | 136/10880 | 0.843245344429684 | 0.98938732346422 | 0.913930459866037 | RACK1/ILF3/CYFIP1/EIF4EBP2/ATF4/ALKBH3/RARA/CNO | 19 | FALSE | FALSE |

| set | ONTOLOGY | ID | Description | GeneRatio | BgRatio | pvalue | p.adjust | qvalue | geneID | Count | contains_NPPA | contains_NPPB |
|---|---|---|---|---|---|---|---|---|---|---|---|---|
| robust_down | BP | GO:0034767 | positive regulation of monoatomic ion transmembrane t | 10/1829 | 76/10880 | 0.843907073168897 | 0.98938732346422 | 0.913930459866037 | KCNIP2/WNK3/PPP3CA/TCAF1/PDPK1/F2RL3/G6PD/FLN | 10 | FALSE | FALSE |
| robust_down | BP | GO:2001237 | negative regulation of extrinsic apoptotic signaling path | 10/1829 | 76/10880 | 0.843907073168897 | 0.98938732346422 | 0.913930459866037 | KLF4/RELA/ICAM1/RIPK1/RAF1/PHIP/SH3RF1/TMBIM1/ | 10 | FALSE | FALSE |
| robust_down | BP | GO:0060048 | cardiac muscle contraction | 17/1829 | 123/10880 | 0.844861820551392 | 0.98938732346422 | 0.913930459866037 | GSN/JUP/SCN3A/AKAP9/MYH6/ZC3H12A/ATP2A2/SMAD | 17 | FALSE | FALSE |
| robust_down | BP | GO:0006942 | regulation of striated muscle contraction | 11/1829 | 83/10880 | 0.84615829665127 | 0.98938732346422 | 0.913930459866037 | JUP/AKAP9/ZC3H12A/ATP2A2/DSG2/JPH1/ADGRD1/PRK | 11 | FALSE | FALSE |
| robust_down | BP | GO:0018212 | peptidyl-tyrosine modification | 11/1829 | 83/10880 | 0.84615829665127 | 0.98938732346422 | 0.913930459866037 | GPRC5A/EGFR/HES1/PDGFRB/PDGFRA/ZFYVE28/ABL2/E | 11 | FALSE | FALSE |
| robust_down | BP | GO:0006352 | DNA-templated transcription initiation | 28/1829 | 195/10880 | 0.846603930444386 | 0.98938732346422 | 0.913930459866037 | KDM1A/CTNNBIP1/EP300/TAF11/MED8/NFKBIZ/FOXO1/ | 28 | FALSE | FALSE |
| robust_down | BP | GO:0022616 | DNA strand elongation | 4/1829 | 34/10880 | 0.846863442180488 | 0.98938732346422 | 0.913930459866037 | POLE/POLA1/RAD50/INO80 | 4 | FALSE | FALSE |
| robust_down | BP | GO:0042304 | regulation of fatty acid biosynthetic process | 4/1829 | 34/10880 | 0.846863442180488 | 0.98938732346422 | 0.913930459866037 | ACADVL/WDTC1/SIRT1/GPIHBP1 | 4 | FALSE | FALSE |
| robust_down | BP | GO:0048753 | pigment granule organization | 4/1829 | 34/10880 | 0.846863442180488 | 0.98938732346422 | 0.913930459866037 | AP3S2/LYST/RAB32/HPS1 | 4 | FALSE | FALSE |
| robust_down | BP | GO:1901976 | regulation of cell cycle checkpoint | 4/1829 | 34/10880 | 0.846863442180488 | 0.98938732346422 | 0.913930459866037 | CDK5RAP2/DUSP1/RFWD3/BRD4 | 4 | FALSE | FALSE |
| robust_down | BP | GO:0009100 | glycoprotein metabolic process | 40/1829 | 272/10880 | 0.846951955941367 | 0.98938732346422 | 0.913930459866037 | MGAT1/ALG12/UST/TMTC2/MAN1A1/CHST7/HS6ST1/G | 40 | FALSE | FALSE |
| robust_down | BP | GO:0009101 | glycoprotein biosynthetic process | 32/1829 | 221/10880 | 0.848206356670369 | 0.98938732346422 | 0.913930459866037 | MGAT1/ALG12/UST/TMTC2/MAN1A1/CHST7/HS6ST1/G | 32 | FALSE | FALSE |
| robust_down | BP | GO:2000779 | regulation of double-strand break repair | 16/1829 | 117/10880 | 0.850686155837018 | 0.98938732346422 | 0.913930459866037 | KDM1A/CREBBP/EPC1/RIF1/RNF169/SIRT1/TRRAP/ACT | 16 | FALSE | FALSE |
| robust_down | BP | GO:0014823 | response to activity | 8/1829 | 63/10880 | 0.853174830459639 | 0.98938732346422 | 0.913930459866037 | TNS2/MMP2/FUT1/ANXA2/FOS/CAT/RYR2/ITGA5 | 8 | FALSE | FALSE |
| robust_down | BP | GO:2000036 | regulation of stem cell population maintenance | 8/1829 | 63/10880 | 0.853174830459639 | 0.98938732346422 | 0.913930459866037 | ING1/NCOA3/SAP30/DSG2/ACTB/BRMS1/KDM3A/BICRA | 8 | FALSE | FALSE |
| robust_down | BP | GO:0006998 | nuclear envelope organization | 7/1829 | 56/10880 | 0.853206911497454 | 0.98938732346422 | 0.913930459866037 | TOR1B/ANKLE2/TMEM201/UBXN2A/CHMP3/RCC1/LPIN | 7 | FALSE | FALSE |
| robust_down | BP | GO:0033555 | multicellular organismal response to stress | 7/1829 | 56/10880 | 0.853206911497454 | 0.98938732346422 | 0.913930459866037 | PPP3CA/SCN3A/SLC1A1/MECP2/NR4A2/DPP4/LARGE1 | 7 | FALSE | FALSE |
| robust_down | BP | GO:0001556 | oocyte maturation | 2/1829 | 19/10880 | 0.85365156234028 | 0.98938732346422 | 0.913930459866037 | NPR2/FOXO3 | 2 | FALSE | FALSE |
| robust_down | BP | GO:0006244 | pyrimidine nucleotide catabolic process | 2/1829 | 19/10880 | 0.85365156234028 | 0.98938732346422 | 0.913930459866037 | DPYD/MBD4 | 2 | FALSE | FALSE |
| robust_down | BP | GO:0006607 | NLS-bearing protein import into nucleus | 2/1829 | 19/10880 | 0.85365156234028 | 0.98938732346422 | 0.913930459866037 | MBTPS1/CBLB | 2 | FALSE | FALSE |
| robust_down | BP | GO:0009147 | pyrimidine nucleoside triphosphate metabolic process | 2/1829 | 19/10880 | 0.85365156234028 | 0.98938732346422 | 0.913930459866037 | AK3/UCK1 | 2 | FALSE | FALSE |
| robust_down | BP | GO:0010092 | specification of animal organ identity | 2/1829 | 19/10880 | 0.85365156234028 | 0.98938732346422 | 0.913930459866037 | BMP2/RBPJ | 2 | FALSE | FALSE |
| robust_down | BP | GO:0030220 | platelet formation | 2/1829 | 19/10880 | 0.85365156234028 | 0.98938732346422 | 0.913930459866037 | ZNF385A/EP300 | 2 | FALSE | FALSE |
| robust_down | BP | GO:0039702 | viral budding via host ESCRT complex | 2/1829 | 19/10880 | 0.85365156234028 | 0.98938732346422 | 0.913930459866037 | VPS37C/CHMP3 | 2 | FALSE | FALSE |
| robust_down | BP | GO:0060339 | negative regulation of type I interferon-mediated signal | 2/1829 | 19/10880 | 0.85365156234028 | 0.98938732346422 | 0.913930459866037 | SAMHD1/EIF4E2 | 2 | FALSE | FALSE |
| robust_down | BP | GO:0060479 | lung cell differentiation | 2/1829 | 19/10880 | 0.85365156234028 | 0.98938732346422 | 0.913930459866037 | THRA/RBPJ | 2 | FALSE | FALSE |
| robust_down | BP | GO:0060487 | lung epithelial cell differentiation | 2/1829 | 19/10880 | 0.85365156234028 | 0.98938732346422 | 0.913930459866037 | THRA/RBPJ | 2 | FALSE | FALSE |
| robust_down | BP | GO:0060561 | apoptotic process involved in morphogenesis | 2/1829 | 19/10880 | 0.85365156234028 | 0.98938732346422 | 0.913930459866037 | TNFRSF1B/TNFRSF1A | 2 | FALSE | FALSE |
| robust_down | BP | GO:0071542 | dopaminergic neuron differentiation | 2/1829 | 19/10880 | 0.85365156234028 | 0.98938732346422 | 0.913930459866037 | RAC1/NR4A2 | 2 | FALSE | FALSE |
| robust_down | BP | GO:0090083 | regulation of inclusion body assembly | 2/1829 | 19/10880 | 0.85365156234028 | 0.98938732346422 | 0.913930459866037 | MARK2/PSMC5 | 2 | FALSE | FALSE |
| robust_down | BP | GO:0090200 | positive regulation of release of cytochrome c from mit | 2/1829 | 19/10880 | 0.85365156234028 | 0.98938732346422 | 0.913930459866037 | PLAUR/BNIP3 | 2 | FALSE | FALSE |
| robust_down | BP | GO:0090670 | RNA localization to Cajal body | 2/1829 | 19/10880 | 0.85365156234028 | 0.98938732346422 | 0.913930459866037 | TCP1/CCT7 | 2 | FALSE | FALSE |
| robust_down | BP | GO:0090671 | telomerase RNA localization to Cajal body | 2/1829 | 19/10880 | 0.85365156234028 | 0.98938732346422 | 0.913930459866037 | TCP1/CCT7 | 2 | FALSE | FALSE |
| robust_down | BP | GO:0090672 | telomerase RNA localization | 2/1829 | 19/10880 | 0.85365156234028 | 0.98938732346422 | 0.913930459866037 | TCP1/CCT7 | 2 | FALSE | FALSE |
| robust_down | BP | GO:0090685 | RNA localization to nucleus | 2/1829 | 19/10880 | 0.85365156234028 | 0.98938732346422 | 0.913930459866037 | TCP1/CCT7 | 2 | FALSE | FALSE |
| robust_down | BP | GO:1900037 | regulation of cellular response to hypoxia | 2/1829 | 19/10880 | 0.85365156234028 | 0.98938732346422 | 0.913930459866037 | ENO1/PIK3CB | 2 | FALSE | FALSE |
| robust_down | BP | GO:1901526 | positive regulation of mitophagy | 2/1829 | 19/10880 | 0.85365156234028 | 0.98938732346422 | 0.913930459866037 | SLC25A4/HTT | 2 | FALSE | FALSE |
| robust_down | BP | GO:1902236 | negative regulation of endoplasmic reticulum stress-indu | 2/1829 | 19/10880 | 0.85365156234028 | 0.98938732346422 | 0.913930459866037 | CREB3/XBP1 | 2 | FALSE | FALSE |
| robust_down | BP | GO:1903779 | regulation of cardiac conduction | 2/1829 | 19/10880 | 0.85365156234028 | 0.98938732346422 | 0.913930459866037 | ATP2A2/RYR2 | 2 | FALSE | FALSE |
| robust_down | BP | GO:2000001 | regulation of DNA damage checkpoint | 2/1829 | 19/10880 | 0.85365156234028 | 0.98938732346422 | 0.913930459866037 | RFWD3/BRD4 | 2 | FALSE | FALSE |
| robust_down | BP | GO:2000050 | regulation of non-canonical Wnt signaling pathway | 2/1829 | 19/10880 | 0.85365156234028 | 0.98938732346422 | 0.913930459866037 | DAAM2/ZNRF3 | 2 | FALSE | FALSE |
| robust_down | BP | GO:0042440 | pigment metabolic process | 6/1829 | 49/10880 | 0.854378443534993 | 0.98938732346422 | 0.913930459866037 | ABCB7/HMBS/NFE2L1/SLC11A2/HMOX2/ALAS1 | 6 | FALSE | FALSE |
| robust_down | BP | GO:0045806 | negative regulation of endocytosis | 6/1829 | 49/10880 | 0.854378443534993 | 0.98938732346422 | 0.913930459866037 | RACK1/RAC1/ANXA2/SDCBP/PRKD1/MCTP1 | 6 | FALSE | FALSE |
| robust_down | BP | GO:0140632 | canonical inflammasome complex assembly | 6/1829 | 49/10880 | 0.854378443534993 | 0.98938732346422 | 0.913930459866037 | PEPD/TLR4/KCNJ8/PRKD1/MAVS/CD36 | 6 | FALSE | FALSE |
| robust_down | BP | GO:0072384 | organelle transport along microtubule | 10/1829 | 77/10880 | 0.855233981708544 | 0.98938732346422 | 0.913930459866037 | ARHGAP21/TMEM201/SYBU/AP3S2/SUN2/RHOT1/KIF16 | 10 | FALSE | FALSE |
| robust_down | BP | GO:0001893 | maternal placenta development | 3/1829 | 27/10880 | 0.855893648086676 | 0.98938732346422 | 0.913930459866037 | JUNB/DEDD/ASH1L | 3 | FALSE | FALSE |
| robust_down | BP | GO:0006270 | DNA replication initiation | 3/1829 | 27/10880 | 0.855893648086676 | 0.98938732346422 | 0.913930459866037 | POLA1/CDK2/PRIM2 | 3 | FALSE | FALSE |
| robust_down | BP | GO:0007606 | sensory perception of chemical stimulus | 3/1829 | 27/10880 | 0.855893648086676 | 0.98938732346422 | 0.913930459866037 | AZGP1/PDE4A/CD36 | 3 | FALSE | FALSE |
| robust_down | BP | GO:0010765 | positive regulation of sodium ion transport | 3/1829 | 27/10880 | 0.855893648086676 | 0.98938732346422 | 0.913930459866037 | WNK3/GPD1L/ACTN4 | 3 | FALSE | FALSE |
| robust_down | BP | GO:0034315 | regulation of Arp2/3 complex-mediated actin nucleation | 3/1829 | 27/10880 | 0.855893648086676 | 0.98938732346422 | 0.913930459866037 | WASF2/CYFIP1/ARFIP2 | 3 | FALSE | FALSE |
| robust_down | BP | GO:0050922 | negative regulation of chemotaxis | 3/1829 | 27/10880 | 0.855893648086676 | 0.98938732346422 | 0.913930459866037 | DUSP1/DPP4/CCL2 | 3 | FALSE | FALSE |
| robust_down | BP | GO:0055078 | sodium ion homeostasis | 3/1829 | 27/10880 | 0.855893648086676 | 0.98938732346422 | 0.913930459866037 | AGTR1/ATP1A1/SLC9B2 | 3 | FALSE | FALSE |
| robust_down | BP | GO:2000819 | regulation of nucleotide-excision repair | 3/1829 | 27/10880 | 0.855893648086676 | 0.98938732346422 | 0.913930459866037 | ACTB/SMARCD2/ARID1B | 3 | FALSE | FALSE |
| robust_down | BP | GO:0072523 | purine-containing compound catabolic process | 18/1829 | 131/10880 | 0.857137581589926 | 0.98938732346422 | 0.913930459866037 | NUPR1/DPYD/EP300/ADA/ENO1/NUDT4/PDE4A/FOXK2/ | 18 | FALSE | FALSE |
| robust_down | BP | GO:0045453 | bone resorption | 5/1829 | 42/10880 | 0.857250417308479 | 0.98938732346422 | 0.913930459866037 | PTH1R/SLC4A2/NOX4/TPP1/CD38 | 5 | FALSE | FALSE |
| robust_down | BP | GO:0045948 | positive regulation of translational initiation | 5/1829 | 42/10880 | 0.857250417308479 | 0.98938732346422 | 0.913930459866037 | EIF2B5/YTHDF1/RHEB/NCK1/EIF2AK4 | 5 | FALSE | FALSE |
| robust_down | BP | GO:0051452 | intracellular pH reduction | 5/1829 | 42/10880 | 0.857250417308479 | 0.98938732346422 | 0.913930459866037 | SLC9A7/ATP6V0A1/SLC4A7/ATP6AP2/ATP6V0A2 | 5 | FALSE | FALSE |
| robust_down | BP | GO:1904062 | regulation of monoatomic cation transmembrane transp | 25/1829 | 177/10880 | 0.857421770178283 | 0.98938732346422 | 0.913930459866037 | KCNIP2/WNK3/PPP3CA/AHNAK/GNB2/NGF/OSR1/FMR1 | 25 | FALSE | FALSE |
| robust_down | BP | GO:0051053 | negative regulation of DNA metabolic process | 12/1829 | 91/10880 | 0.858911510590144 | 0.98938732346422 | 0.913930459866037 | MSH6/DUSP1/RIF1/RNF169/XRCC5/MAD2L2/HNRNPU/T | 12 | FALSE | FALSE |
| robust_down | BP | GO:0006302 | double-strand break repair | 37/1829 | 255/10880 | 0.860509261011099 | 0.98938732346422 | 0.913930459866037 | KDM1A/WRN/CREBBP/RBBP8/TNKS1BP1/POLA1/MARF1 | 37 | FALSE | FALSE |
| robust_down | BP | GO:0150117 | positive regulation of cell-substrate junction organizatio | 4/1829 | 35/10880 | 0.862765062584248 | 0.98938732346422 | 0.913930459866037 | TEK/RAC1/SMAD3/RHOU | 4 | FALSE | FALSE |
| robust_down | BP | GO:1900225 | regulation of NLRP3 inflammasome complex assembly | 4/1829 | 35/10880 | 0.862765062584248 | 0.98938732346422 | 0.913930459866037 | TLR4/PRKD1/MAVS/CD36 | 4 | FALSE | FALSE |

| set | ONTOLOGY | ID | Description | GeneRatio | BgRatio | pvalue | p.adjust | qvalue | geneID | Count | contains_NPPA | contains_NPPB |
|---|---|---|---|---|---|---|---|---|---|---|---|---|
| robust_down | BP | GO:2000008 | regulation of protein localization to cell surface | 4/1829 | 35/10880 | 0.862765062584248 | 0.98938732346422 | 0.913930459866037 | KCNAB2/STX3/GPD1L/TM9SF4 | 4 | FALSE | FALSE |
| robust_down | BP | GO:0003281 | ventricular septum development | 8/1829 | 64/10880 | 0.864959890167711 | 0.98938732346422 | 0.913930459866037 | HES1/TGFBR3/TBX3/TGFBR2/SMAD4/TGFBR1/HEYL/RBP | 8 | FALSE | FALSE |
| robust_down | BP | GO:0031397 | negative regulation of protein ubiquitination | 8/1829 | 64/10880 | 0.864959890167711 | 0.98938732346422 | 0.913930459866037 | SPRY2/UBXN1/RPL5/MAD2L2/ARRB2/PRKCE/PPIA/DNAJ | 8 | FALSE | FALSE |
| robust_down | BP | GO:1904262 | negative regulation of TORC1 signaling | 8/1829 | 64/10880 | 0.864959890167711 | 0.98938732346422 | 0.913930459866037 | SZT2/DEPTOR/NPC1/CASTOR2/YWHAZ/SEH1L/PIM1/SP | 8 | FALSE | FALSE |
| robust_down | BP | GO:0008625 | extrinsic apoptotic signaling pathway via death domain | 9/1829 | 71/10880 | 0.865131760724437 | 0.98938732346422 | 0.913930459866037 | ICAM1/MADD/RAF1/NGF/DAXX/DEDD/TMBIM1/TNFRSF | 9 | FALSE | FALSE |
| robust_down | BP | GO:0060260 | regulation of transcription initiation by RNA polymerase | 9/1829 | 71/10880 | 0.865131760724437 | 0.98938732346422 | 0.913930459866037 | CTNNBIP1/TAF11/MED8/FOXO1/THRA/PPM1D/TAF4B/T | 9 | FALSE | FALSE |
| robust_down | BP | GO:0060419 | heart growth | 9/1829 | 71/10880 | 0.865131760724437 | 0.98938732346422 | 0.913930459866037 | SKI/ACACB/TGFBR3/MYH6/GSK3A/G6PD/TGFBR1/PIM1/ | 9 | FALSE | FALSE |
| robust_down | BP | GO:0001959 | regulation of cytokine-mediated signaling pathway | 18/1829 | 132/10880 | 0.86544391336467 | 0.98938732346422 | 0.913930459866037 | AXL/RIPK1/CSF1/ULK1/CREBRF/SPATA2/USP25/NRDC/ | 18 | FALSE | FALSE |
| robust_down | BP | GO:0000381 | regulation of alternative mRNA splicing, via spliceosome | 7/1829 | 57/10880 | 0.865619925046335 | 0.98938732346422 | 0.913930459866037 | PTBP1/PUF60/RBM19/FMR1/HNRNPU/DDX5/RBPMS2 | 7 | FALSE | FALSE |
| robust_down | BP | GO:1902017 | regulation of cilium assembly | 7/1829 | 57/10880 | 0.865619925046335 | 0.98938732346422 | 0.913930459866037 | LPAR1/RAB11A/GDI2/IFT140/TESK1/HTT/CEP120 | 7 | FALSE | FALSE |
| robust_down | BP | GO:2000059 | negative regulation of ubiquitin-dependent protein catal | 7/1829 | 57/10880 | 0.865619925046335 | 0.98938732346422 | 0.913930459866037 | UBXN1/RPL5/BAG6/PSEN1/SENP1/TLK2/SGTA | 7 | FALSE | FALSE |
| robust_down | BP | GO:0051347 | positive regulation of transferase activity | 15/1829 | 112/10880 | 0.865828892055544 | 0.98938732346422 | 0.913930459866037 | RPS2/SASH1/PDGFRB/SIRT1/XRCC5/MAP3K4/PTK2/TAB2 | 15 | FALSE | FALSE |
| robust_down | BP | GO:0000281 | mitotic cytokinesis | 10/1829 | 78/10880 | 0.865900399079881 | 0.98938732346422 | 0.913930459866037 | IST1/RAB11A/CHMP3/EXOC3/SPTBN1/SNX9/IQGAP1/ | 10 | FALSE | FALSE |
| robust_down | BP | GO:1903311 | regulation of mRNA metabolic process | 37/1829 | 256/10880 | 0.866522348707325 | 0.98938732346422 | 0.913930459866037 | ZFP36L2/PTBP1/TNKS1BP1/PUF60/RBM19/NPM1/DIS3L | 37 | FALSE | FALSE |
| robust_down | BP | GO:0039532 | negative regulation of cytoplasmic pattern recognition r | 6/1829 | 50/10880 | 0.867462813163417 | 0.98938732346422 | 0.913930459866037 | PTPRS/GPATCH3/UFD1/RNF125/SMPDL3A/ITCH | 6 | FALSE | FALSE |
| robust_down | BP | GO:0048814 | regulation of dendrite morphogenesis | 6/1829 | 50/10880 | 0.867462813163417 | 0.98938732346422 | 0.913930459866037 | PARP6/BAIAP2/PPP3CA/ANKRD27/DBN1/NFATC4 | 6 | FALSE | FALSE |
| robust_down | BP | GO:0086065 | cell communication involved in cardiac conduction | 6/1829 | 50/10880 | 0.867462813163417 | 0.98938732346422 | 0.913930459866037 | JUP/DSG2/ATP1A1/FLNA/DSP/RYR2 | 6 | FALSE | FALSE |
| robust_down | BP | GO:1904063 | negative regulation of cation transmembrane transport | 6/1829 | 50/10880 | 0.867462813163417 | 0.98938732346422 | 0.913930459866037 | PPP3CA/OSR1/FMR1/PRKCE/YWHAE/SESTD1 | 6 | FALSE | FALSE |
| robust_down | BP | GO:0000076 | DNA replication checkpoint signaling | 1/1829 | 11/10880 | 0.86808310950886 | 0.98938732346422 | 0.913930459866037 | MDC1 | 1 | FALSE | FALSE |
| robust_down | BP | GO:0000338 | protein deneddylation | 1/1829 | 11/10880 | 0.86808310950886 | 0.98938732346422 | 0.913930459866037 | COPS3 | 1 | FALSE | FALSE |
| robust_down | BP | GO:0001682 | tRNA 5'-leader removal | 1/1829 | 11/10880 | 0.86808310950886 | 0.98938732346422 | 0.913930459866037 | RPP25 | 1 | FALSE | FALSE |
| robust_down | BP | GO:0001759 | organ induction | 1/1829 | 11/10880 | 0.86808310950886 | 0.98938732346422 | 0.913930459866037 | BMP2 | 1 | FALSE | FALSE |
| robust_down | BP | GO:0002475 | antigen processing and presentation via MHC class Ib | 1/1829 | 11/10880 | 0.86808310950886 | 0.98938732346422 | 0.913930459866037 | AZGP1 | 1 | FALSE | FALSE |
| robust_down | BP | GO:0002524 | hypersensitivity | 1/1829 | 11/10880 | 0.86808310950886 | 0.98938732346422 | 0.913930459866037 | C3 | 1 | FALSE | FALSE |
| robust_down | BP | GO:0003183 | mitral valve morphogenesis | 1/1829 | 11/10880 | 0.86808310950886 | 0.98938732346422 | 0.913930459866037 | NAGLU | 1 | FALSE | FALSE |
| robust_down | BP | GO:0003207 | cardiac chamber formation | 1/1829 | 11/10880 | 0.86808310950886 | 0.98938732346422 | 0.913930459866037 | BMP2 | 1 | FALSE | FALSE |
| robust_down | BP | GO:0006213 | pyrimidine nucleoside metabolic process | 1/1829 | 11/10880 | 0.86808310950886 | 0.98938732346422 | 0.913930459866037 | DPYD | 1 | FALSE | FALSE |
| robust_down | BP | GO:0006883 | intracellular sodium ion homeostasis | 1/1829 | 11/10880 | 0.86808310950886 | 0.98938732346422 | 0.913930459866037 | ATP1A1 | 1 | FALSE | FALSE |
| robust_down | BP | GO:0006983 | ER overload response | 1/1829 | 11/10880 | 0.86808310950886 | 0.98938732346422 | 0.913930459866037 | TMCO1 | 1 | FALSE | FALSE |
| robust_down | BP | GO:0007100 | mitotic centrosome separation | 1/1829 | 11/10880 | 0.86808310950886 | 0.98938732346422 | 0.913930459866037 | NDEL1 | 1 | FALSE | FALSE |
| robust_down | BP | GO:0007512 | adult heart development | 1/1829 | 11/10880 | 0.86808310950886 | 0.98938732346422 | 0.913930459866037 | MYH6 | 1 | FALSE | FALSE |
| robust_down | BP | GO:0009209 | pyrimidine ribonucleoside triphosphate biosynthetic pro | 1/1829 | 11/10880 | 0.86808310950886 | 0.98938732346422 | 0.913930459866037 | UCK1 | 1 | FALSE | FALSE |
| robust_down | BP | GO:0009650 | UV protection | 1/1829 | 11/10880 | 0.86808310950886 | 0.98938732346422 | 0.913930459866037 | CAT | 1 | FALSE | FALSE |
| robust_down | BP | GO:0018146 | keratan sulfate proteoglycan biosynthetic process | 1/1829 | 11/10880 | 0.86808310950886 | 0.98938732346422 | 0.913930459866037 | B3GNT7 | 1 | FALSE | FALSE |
| robust_down | BP | GO:0021670 | lateral ventricle development | 1/1829 | 11/10880 | 0.86808310950886 | 0.98938732346422 | 0.913930459866037 | TSKU | 1 | FALSE | FALSE |
| robust_down | BP | GO:0021783 | preganglionic parasympathetic fiber development | 1/1829 | 11/10880 | 0.86808310950886 | 0.98938732346422 | 0.913930459866037 | HES1 | 1 | FALSE | FALSE |
| robust_down | BP | GO:0030397 | membrane disassembly | 1/1829 | 11/10880 | 0.86808310950886 | 0.98938732346422 | 0.913930459866037 | LPIN1 | 1 | FALSE | FALSE |
| robust_down | BP | GO:0030949 | positive regulation of vascular endothelial growth facto | 1/1829 | 11/10880 | 0.86808310950886 | 0.98938732346422 | 0.913930459866037 | ITGA5 | 1 | FALSE | FALSE |
| robust_down | BP | GO:0031000 | response to caffeine | 1/1829 | 11/10880 | 0.86808310950886 | 0.98938732346422 | 0.913930459866037 | RYR2 | 1 | FALSE | FALSE |
| robust_down | BP | GO:0031293 | membrane protein intracellular domain proteolysis | 1/1829 | 11/10880 | 0.86808310950886 | 0.98938732346422 | 0.913930459866037 | MBTPS1 | 1 | FALSE | FALSE |
| robust_down | BP | GO:0032328 | alanine transport | 1/1829 | 11/10880 | 0.86808310950886 | 0.98938732346422 | 0.913930459866037 | SLC7A8 | 1 | FALSE | FALSE |
| robust_down | BP | GO:0033539 | fatty acid beta-oxidation using acyl-CoA dehydrogenase | 1/1829 | 11/10880 | 0.86808310950886 | 0.98938732346422 | 0.913930459866037 | ACADVL | 1 | FALSE | FALSE |
| robust_down | BP | GO:0034086 | maintenance of sister chromatid cohesion | 1/1829 | 11/10880 | 0.86808310950886 | 0.98938732346422 | 0.913930459866037 | NSMCE2 | 1 | FALSE | FALSE |
| robust_down | BP | GO:0034088 | maintenance of mitotic sister chromatid cohesion | 1/1829 | 11/10880 | 0.86808310950886 | 0.98938732346422 | 0.913930459866037 | NSMCE2 | 1 | FALSE | FALSE |
| robust_down | BP | GO:0034145 | positive regulation of toll-like receptor 4 signaling path | 1/1829 | 11/10880 | 0.86808310950886 | 0.98938732346422 | 0.913930459866037 | CD14 | 1 | FALSE | FALSE |
| robust_down | BP | GO:0035519 | protein K29-linked ubiquitination | 1/1829 | 11/10880 | 0.86808310950886 | 0.98938732346422 | 0.913930459866037 | ITCH | 1 | FALSE | FALSE |
| robust_down | BP | GO:0042104 | positive regulation of activated T cell proliferation | 1/1829 | 11/10880 | 0.86808310950886 | 0.98938732346422 | 0.913930459866037 | PPP3CA | 1 | FALSE | FALSE |
| robust_down | BP | GO:0042531 | positive regulation of tyrosine phosphorylation of STAT | 1/1829 | 11/10880 | 0.86808310950886 | 0.98938732346422 | 0.913930459866037 | HES1 | 1 | FALSE | FALSE |
| robust_down | BP | GO:0042797 | tRNA transcription by RNA polymerase III | 1/1829 | 11/10880 | 0.86808310950886 | 0.98938732346422 | 0.913930459866037 | GTF3C2 | 1 | FALSE | FALSE |
| robust_down | BP | GO:0045050 | protein insertion into ER membrane by stop-transfer | 1/1829 | 11/10880 | 0.86808310950886 | 0.98938732346422 | 0.913930459866037 | EMC1 | 1 | FALSE | FALSE |
| robust_down | BP | GO:0045198 | establishment of epithelial cell apical/basal polarity | 1/1829 | 11/10880 | 0.86808310950886 | 0.98938732346422 | 0.913930459866037 | RHOA | 1 | FALSE | FALSE |
| robust_down | BP | GO:0045762 | positive regulation of adenylate cyclase activity | 1/1829 | 11/10880 | 0.86808310950886 | 0.98938732346422 | 0.913930459866037 | CAP1 | 1 | FALSE | FALSE |
| robust_down | BP | GO:0046007 | negative regulation of activated T cell proliferation | 1/1829 | 11/10880 | 0.86808310950886 | 0.98938732346422 | 0.913930459866037 | LRRC32 | 1 | FALSE | FALSE |
| robust_down | BP | GO:0046851 | negative regulation of bone remodeling | 1/1829 | 11/10880 | 0.86808310950886 | 0.98938732346422 | 0.913930459866037 | CD38 | 1 | FALSE | FALSE |
| robust_down | BP | GO:0048251 | elastic fiber assembly | 1/1829 | 11/10880 | 0.86808310950886 | 0.98938732346422 | 0.913930459866037 | FBLN5 | 1 | FALSE | FALSE |
| robust_down | BP | GO:0048486 | parasympathetic nervous system development | 1/1829 | 11/10880 | 0.86808310950886 | 0.98938732346422 | 0.913930459866037 | HES1 | 1 | FALSE | FALSE |
| robust_down | BP | GO:0048643 | positive regulation of skeletal muscle tissue developmen | 1/1829 | 11/10880 | 0.86808310950886 | 0.98938732346422 | 0.913930459866037 | NACA | 1 | FALSE | FALSE |
| robust_down | BP | GO:0048820 | hair follicle maturation | 1/1829 | 11/10880 | 0.86808310950886 | 0.98938732346422 | 0.913930459866037 | RBPJ | 1 | FALSE | FALSE |
| robust_down | BP | GO:0050746 | regulation of lipoprotein metabolic process | 1/1829 | 11/10880 | 0.86808310950886 | 0.98938732346422 | 0.913930459866037 | APOD | 1 | FALSE | FALSE |
| robust_down | BP | GO:0050802 | circadian sleep/wake cycle, sleep | 1/1829 | 11/10880 | 0.86808310950886 | 0.98938732346422 | 0.913930459866037 | ADA | 1 | FALSE | FALSE |
| robust_down | BP | GO:0050855 | regulation of B cell receptor signaling pathway | 1/1829 | 11/10880 | 0.86808310950886 | 0.98938732346422 | 0.913930459866037 | PLCL2 | 1 | FALSE | FALSE |
| robust_down | BP | GO:0051036 | regulation of endosome size | 1/1829 | 11/10880 | 0.86808310950886 | 0.98938732346422 | 0.913930459866037 | CHMP3 | 1 | FALSE | FALSE |

| set | ONTOLOGY | ID | Description | GeneRatio | BgRatio | pvalue | p.adjust | qvalue | geneID | Count | contains_NPPA | contains_NPPB |
|---|---|---|---|---|---|---|---|---|---|---|---|---|
| robust_down | BP | GO:0051081 | nuclear membrane disassembly | 1/1829 | 11/10880 | 0.86808310950886 | 0.98938732346422 | 0.913930459866037 | LPIN1 | 1 | FALSE | FALSE |
| robust_down | BP | GO:0051590 | positive regulation of neurotransmitter transport | 1/1829 | 11/10880 | 0.86808310950886 | 0.98938732346422 | 0.913930459866037 | PPP3CA | 1 | FALSE | FALSE |
| robust_down | BP | GO:0055081 | monoatomic anion homeostasis | 1/1829 | 11/10880 | 0.86808310950886 | 0.98938732346422 | 0.913930459866037 | SLC12A7 | 1 | FALSE | FALSE |
| robust_down | BP | GO:0060856 | establishment of blood-brain barrier | 1/1829 | 11/10880 | 0.86808310950886 | 0.98938732346422 | 0.913930459866037 | ABCB1 | 1 | FALSE | FALSE |
| robust_down | BP | GO:0062028 | regulation of stress granule assembly | 1/1829 | 11/10880 | 0.86808310950886 | 0.98938732346422 | 0.913930459866037 | G3BP1 | 1 | FALSE | FALSE |
| robust_down | BP | GO:0070142 | synaptic vesicle budding | 1/1829 | 11/10880 | 0.86808310950886 | 0.98938732346422 | 0.913930459866037 | AP3S2 | 1 | FALSE | FALSE |
| robust_down | BP | GO:0071028 | nuclear mRNA surveillance | 1/1829 | 11/10880 | 0.86808310950886 | 0.98938732346422 | 0.913930459866037 | EXOSC6 | 1 | FALSE | FALSE |
| robust_down | BP | GO:0090399 | replicative senescence | 1/1829 | 11/10880 | 0.86808310950886 | 0.98938732346422 | 0.913930459866037 | WRN | 1 | FALSE | FALSE |
| robust_down | BP | GO:0097067 | cellular response to thyroid hormone stimulus | 1/1829 | 11/10880 | 0.86808310950886 | 0.98938732346422 | 0.913930459866037 | CTSH | 1 | FALSE | FALSE |
| robust_down | BP | GO:0140131 | positive regulation of lymphocyte chemotaxis | 1/1829 | 11/10880 | 0.86808310950886 | 0.98938732346422 | 0.913930459866037 | ADAM17 | 1 | FALSE | FALSE |
| robust_down | BP | GO:0141201 | pyroptotic cell death | 1/1829 | 11/10880 | 0.86808310950886 | 0.98938732346422 | 0.913930459866037 | ZDHHC9 | 1 | FALSE | FALSE |
| robust_down | BP | GO:0180012 | co-transcriptional RNA 3'-end processing, cleavage and | 1/1829 | 11/10880 | 0.86808310950886 | 0.98938732346422 | 0.913930459866037 | SSU72 | 1 | FALSE | FALSE |
| robust_down | BP | GO:1900864 | mitochondrial RNA modification | 1/1829 | 11/10880 | 0.86808310950886 | 0.98938732346422 | 0.913930459866037 | MTO1 | 1 | FALSE | FALSE |
| robust_down | BP | GO:1901857 | positive regulation of cellular respiration | 1/1829 | 11/10880 | 0.86808310950886 | 0.98938732346422 | 0.913930459866037 | NUPR1 | 1 | FALSE | FALSE |
| robust_down | BP | GO:1902033 | regulation of hematopoietic stem cell proliferation | 1/1829 | 11/10880 | 0.86808310950886 | 0.98938732346422 | 0.913930459866037 | PIM1 | 1 | FALSE | FALSE |
| robust_down | BP | GO:1902412 | regulation of mitotic cytokinesis | 1/1829 | 11/10880 | 0.86808310950886 | 0.98938732346422 | 0.913930459866037 | RAB11A | 1 | FALSE | FALSE |
| robust_down | BP | GO:1902931 | negative regulation of alcohol biosynthetic process | 1/1829 | 11/10880 | 0.86808310950886 | 0.98938732346422 | 0.913930459866037 | BMP2 | 1 | FALSE | FALSE |
| robust_down | BP | GO:1903019 | negative regulation of glycoprotein metabolic process | 1/1829 | 11/10880 | 0.86808310950886 | 0.98938732346422 | 0.913930459866037 | CST3 | 1 | FALSE | FALSE |
| robust_down | BP | GO:1905907 | negative regulation of amyloid fibril formation | 1/1829 | 11/10880 | 0.86808310950886 | 0.98938732346422 | 0.913930459866037 | LDLR | 1 | FALSE | FALSE |
| robust_down | BP | GO:2000197 | regulation of ribonucleoprotein complex localization | 1/1829 | 11/10880 | 0.86808310950886 | 0.98938732346422 | 0.913930459866037 | THOC2 | 1 | FALSE | FALSE |
| robust_down | BP | GO:0032984 | protein-containing complex disassembly | 31/1829 | 218/10880 | 0.870946547879977 | 0.98938732346422 | 0.913930459866037 | GSN/EPS8/TOM1/MCOLN1/TBC1D25/NAPA/EIF5AL1/TM | 31 | FALSE | FALSE |
| robust_down | BP | GO:0006110 | regulation of glycolytic process | 5/1829 | 43/10880 | 0.871034525303535 | 0.98938732346422 | 0.913930459866037 | NUPR1/EP300/PSEN1/JMJD8/GIT1 | 5 | FALSE | FALSE |
| robust_down | BP | GO:0030811 | regulation of nucleotide catabolic process | 5/1829 | 43/10880 | 0.871034525303535 | 0.98938732346422 | 0.913930459866037 | NUPR1/EP300/PSEN1/JMJD8/GIT1 | 5 | FALSE | FALSE |
| robust_down | BP | GO:0033121 | regulation of purine nucleotide catabolic process | 5/1829 | 43/10880 | 0.871034525303535 | 0.98938732346422 | 0.913930459866037 | NUPR1/EP300/PSEN1/JMJD8/GIT1 | 5 | FALSE | FALSE |
| robust_down | BP | GO:2001222 | regulation of neuron migration | 5/1829 | 43/10880 | 0.871034525303535 | 0.98938732346422 | 0.913930459866037 | SHTN1/RAC1/FLNA/ADAM17/ADGRG1 | 5 | FALSE | FALSE |
| robust_down | BP | GO:0016358 | dendrite development | 25/1829 | 179/10880 | 0.871591526184169 | 0.98938732346422 | 0.913930459866037 | NLGN2/PTPRS/LPAR1/PARP6/BAIAP2/LZTS3/DVL1/PPP | 25 | FALSE | FALSE |
| robust_down | BP | GO:0032259 | methylation | 25/1829 | 179/10880 | 0.871591526184169 | 0.98938732346422 | 0.913930459866037 | SETD1A/TPMT/EHMT1/TRMT2B/TRMT44/SETD5/COMTD | 25 | FALSE | FALSE |
| robust_down | BP | GO:0010644 | cell communication by electrical coupling | 3/1829 | 28/10880 | 0.872632819773151 | 0.98938732346422 | 0.913930459866037 | DBN1/ATP1A1/RYR2 | 3 | FALSE | FALSE |
| robust_down | BP | GO:0032872 | regulation of stress-activated MAPK cascade | 3/1829 | 28/10880 | 0.872632819773151 | 0.98938732346422 | 0.913930459866037 | FOXO1/TLR4/PPIA | 3 | FALSE | FALSE |
| robust_down | BP | GO:0051894 | positive regulation of focal adhesion assembly | 3/1829 | 28/10880 | 0.872632819773151 | 0.98938732346422 | 0.913930459866037 | TEK/RAC1/SMAD3 | 3 | FALSE | FALSE |
| robust_down | BP | GO:0006312 | mitotic recombination | 2/1829 | 20/10880 | 0.873201543332762 | 0.98938732346422 | 0.913930459866037 | NSMCE2/RAD50 | 2 | FALSE | FALSE |
| robust_down | BP | GO:0007042 | lysosomal lumen acidification | 2/1829 | 20/10880 | 0.873201543332762 | 0.98938732346422 | 0.913930459866037 | ATP6V0A1/ATP6AP2 | 2 | FALSE | FALSE |
| robust_down | BP | GO:0007143 | female meiotic nuclear division | 2/1829 | 20/10880 | 0.873201543332762 | 0.98938732346422 | 0.913930459866037 | MARF1/MASTL | 2 | FALSE | FALSE |
| robust_down | BP | GO:0014047 | glutamate secretion | 2/1829 | 20/10880 | 0.873201543332762 | 0.98938732346422 | 0.913930459866037 | KCNJ8/BEST1 | 2 | FALSE | FALSE |
| robust_down | BP | GO:0019369 | arachidonate metabolic process | 2/1829 | 20/10880 | 0.873201543332762 | 0.98938732346422 | 0.913930459866037 | DAGLA/ABHD12 | 2 | FALSE | FALSE |
| robust_down | BP | GO:0021680 | cerebellar Purkinje cell layer development | 2/1829 | 20/10880 | 0.873201543332762 | 0.98938732346422 | 0.913930459866037 | NAGLU/RORA | 2 | FALSE | FALSE |
| robust_down | BP | GO:0040018 | positive regulation of multicellular organism growth | 2/1829 | 20/10880 | 0.873201543332762 | 0.98938732346422 | 0.913930459866037 | CSF1/EZR | 2 | FALSE | FALSE |
| robust_down | BP | GO:0046339 | diacylglycerol metabolic process | 2/1829 | 20/10880 | 0.873201543332762 | 0.98938732346422 | 0.913930459866037 | DAGLA/GPAT4 | 2 | FALSE | FALSE |
| robust_down | BP | GO:0051984 | positive regulation of chromosome segregation | 2/1829 | 20/10880 | 0.873201543332762 | 0.98938732346422 | 0.913930459866037 | HNRNPU/NCAPD3 | 2 | FALSE | FALSE |
| robust_down | BP | GO:0060396 | growth hormone receptor signaling pathway | 2/1829 | 20/10880 | 0.873201543332762 | 0.98938732346422 | 0.913930459866037 | STAT6/PTK2 | 2 | FALSE | FALSE |
| robust_down | BP | GO:0070935 | 3'-UTR-mediated mRNA stabilization | 2/1829 | 20/10880 | 0.873201543332762 | 0.98938732346422 | 0.913930459866037 | ZFP36/QKI | 2 | FALSE | FALSE |
| robust_down | BP | GO:0072529 | pyrimidine-containing compound catabolic process | 2/1829 | 20/10880 | 0.873201543332762 | 0.98938732346422 | 0.913930459866037 | DPYD/MBD4 | 2 | FALSE | FALSE |
| robust_down | BP | GO:1900017 | positive regulation of cytokine production involved in i | 2/1829 | 20/10880 | 0.873201543332762 | 0.98938732346422 | 0.913930459866037 | TLR4/TICAM1 | 2 | FALSE | FALSE |
| robust_down | BP | GO:1905606 | regulation of presynapse assembly | 2/1829 | 20/10880 | 0.873201543332762 | 0.98938732346422 | 0.913930459866037 | NLGN2/CBLN1 | 2 | FALSE | FALSE |
| robust_down | BP | GO:2000178 | negative regulation of neural precursor cell proliferation | 2/1829 | 20/10880 | 0.873201543332762 | 0.98938732346422 | 0.913930459866037 | GATA2/LIMS2 | 2 | FALSE | FALSE |
| robust_down | BP | GO:0061462 | protein localization to lysosome | 8/1829 | 65/10880 | 0.875964417529292 | 0.98938732346422 | 0.913930459866037 | SH3BP4/SZT2/SNX16/HGS/PIK3R4/VPS53/VPS54/MFSD1 | 8 | FALSE | FALSE |
| robust_down | BP | GO:0044773 | mitotic DNA damage checkpoint signaling | 7/1829 | 58/10880 | 0.877157778333268 | 0.98938732346422 | 0.913930459866037 | FOXO4/FOXN3/CDK2/RINT1/MBTPS1/RFWD3/MDC1 | 7 | FALSE | FALSE |
| robust_down | BP | GO:1903578 | regulation of ATP metabolic process | 7/1829 | 58/10880 | 0.877157778333268 | 0.98938732346422 | 0.913930459866037 | PID1/NUPR1/EP300/ENO1/PSEN1/JMJD8/GIT1 | 7 | FALSE | FALSE |
| robust_down | BP | GO:0003016 | respiratory system process | 4/1829 | 36/10880 | 0.877230661827757 | 0.98938732346422 | 0.913930459866037 | NLGN2/MECP2/YWHAZ/ZFAND5 | 4 | FALSE | FALSE |
| robust_down | BP | GO:0009994 | oocyte differentiation | 4/1829 | 36/10880 | 0.877230661827757 | 0.98938732346422 | 0.913930459866037 | YTHDC2/NPR2/KMT2D/FOXO3 | 4 | FALSE | FALSE |
| robust_down | BP | GO:0010656 | negative regulation of muscle cell apoptotic process | 4/1829 | 36/10880 | 0.877230661827757 | 0.98938732346422 | 0.913930459866037 | NUPR1/NACA/ZC3H12A/PDPK1 | 4 | FALSE | FALSE |
| robust_down | BP | GO:0045071 | negative regulation of viral genome replication | 4/1829 | 36/10880 | 0.877230661827757 | 0.98938732346422 | 0.913930459866037 | ILF3/IFITM2/INPP5K/MAVS | 4 | FALSE | FALSE |
| robust_down | BP | GO:0048599 | oocyte development | 4/1829 | 36/10880 | 0.877230661827757 | 0.98938732346422 | 0.913930459866037 | YTHDC2/NPR2/KMT2D/FOXO3 | 4 | FALSE | FALSE |
| robust_down | BP | GO:0051100 | negative regulation of binding | 4/1829 | 36/10880 | 0.877230661827757 | 0.98938732346422 | 0.913930459866037 | RACK1/ADAM15/ZNF593/PSEN1 | 4 | FALSE | FALSE |
| robust_down | BP | GO:0061001 | regulation of dendritic spine morphogenesis | 4/1829 | 36/10880 | 0.877230661827757 | 0.98938732346422 | 0.913930459866037 | BAIAP2/LZTS3/DBN1/ARHGAP44 | 4 | FALSE | FALSE |
| robust_down | BP | GO:0090317 | negative regulation of intracellular protein transport | 4/1829 | 36/10880 | 0.877230661827757 | 0.98938732346422 | 0.913930459866037 | APOD/NFKBIA/RANGAP1/CD36 | 4 | FALSE | FALSE |
| robust_down | BP | GO:0032412 | regulation of monoatomic ion transmembrane transport | 6/1829 | 51/10880 | 0.879553807032629 | 0.98938732346422 | 0.913930459866037 | WNK3/AHNAK/TCAF1/FMR1/HTT/ACTN4 | 6 | FALSE | FALSE |
| robust_down | BP | GO:0038034 | signal transduction in absence of ligand | 6/1829 | 51/10880 | 0.879553807032629 | 0.98938732346422 | 0.913930459866037 | KLF4/RIPK1/MKNK2/NGF/GSK3A/FOXO3 | 6 | FALSE | FALSE |
| robust_down | BP | GO:0097192 | extrinsic apoptotic signaling pathway in absence of ligan | 6/1829 | 51/10880 | 0.879553807032629 | 0.98938732346422 | 0.913930459866037 | KLF4/RIPK1/MKNK2/NGF/GSK3A/FOXO3 | 6 | FALSE | FALSE |
| robust_down | BP | GO:0051276 | chromosome organization | 59/1829 | 399/10880 | 0.880071403960581 | 0.98938732346422 | 0.913930459866037 | KLF4/STAG1/WRN/ZW10/STAG2/TNKS1BP1/CDK5RAP2/ | 59 | FALSE | FALSE |
| robust_down | BP | GO:0006354 | DNA-templated transcription elongation | 18/1829 | 134/10880 | 0.880929517796361 | 0.98938732346422 | 0.913930459866037 | CDK13/MED8/SETD5/ADRM1/INTS1/TCEA1/PWWP2B/IN | 18 | FALSE | FALSE |
| robust_down | BP | GO:0006941 | striated muscle contraction | 21/1829 | 154/10880 | 0.880976359944414 | 0.98938732346422 | 0.913930459866037 | GSN/JUP/SCN3A/AKAP9/MYH6/ZC3H12A/ATP2A2/SMAD | 21 | FALSE | FALSE |

| set | ONTOLOGY | ID | Description | GeneRatio | BgRatio | pvalue | p.adjust | qvalue | geneID | Count | contains_NPPA | contains_NPPB |
|---|---|---|---|---|---|---|---|---|---|---|---|---|
| robust_down | BP | GO:0009261 | ribonucleotide catabolic process | 15/1829 | 114/10880 | 0.882444095045194 | 0.98938732346422 | 0.913930459866037 | NUPR1/DPYD/EP300/ADA/ENO1/NUDT4/PDE4A/FOXK2/ | 15 | FALSE | FALSE |
| robust_down | BP | GO:0007600 | sensory perception | 33/1829 | 233/10880 | 0.882910730987964 | 0.98938732346422 | 0.913930459866037 | TIMP3/SPRY2/NLGN2/MYO7A/TMEM87A/EPAS1/CEP25[illegible] | 33 | FALSE | FALSE |
| robust_down | BP | GO:0031098 | stress-activated protein kinase signaling cascade | 5/1829 | 44/10880 | 0.883674401299248 | 0.98938732346422 | 0.913930459866037 | FOXO1/MAP3K5/CD2AP/TLR4/PPIA | 5 | FALSE | FALSE |
| robust_down | BP | GO:1904035 | regulation of epithelial cell apoptotic process | 5/1829 | 44/10880 | 0.883674401299248 | 0.98938732346422 | 0.913930459866037 | GSN/NUPR1/NPC1/ITGB3BP/ZFP36 | 5 | FALSE | FALSE |
| robust_down | BP | GO:0006368 | transcription elongation by RNA polymerase II | 16/1829 | 121/10880 | 0.884266137539181 | 0.98938732346422 | 0.913930459866037 | CDK13/MED8/ADRM1/INTS1/TCEA1/PWWP2B/INTS6/G[illegible] | 16 | FALSE | FALSE |
| robust_down | BP | GO:1904064 | positive regulation of cation transmembrane transport | 9/1829 | 73/10880 | 0.885455382899236 | 0.98938732346422 | 0.913930459866037 | KCNIP2/WNK3/PPP3CA/PDPK1/F2RL3/G6PD/FLNA/HTT/ | 9 | FALSE | FALSE |
| robust_down | BP | GO:0003341 | cilium movement | 11/1829 | 87/10880 | 0.88570816375501 | 0.98938732346422 | 0.913930459866037 | TTLL5/PLTP/APOB/CCNYL1/CFAP77/POC1B/ASH1L/VPS1 | 11 | FALSE | FALSE |
| robust_down | BP | GO:0007035 | vacuolar acidification | 3/1829 | 29/10880 | 0.887626360070508 | 0.98938732346422 | 0.913930459866037 | ATP6V0A1/ATP6AP2/ATP6V0A2 | 3 | FALSE | FALSE |
| robust_down | BP | GO:0010882 | regulation of cardiac muscle contraction by calcium ion s | 3/1829 | 29/10880 | 0.887626360070508 | 0.98938732346422 | 0.913930459866037 | ATP2A2/JPH1/RYR2 | 3 | FALSE | FALSE |
| robust_down | BP | GO:0043903 | regulation of biological process involved in symbiotic int | 3/1829 | 29/10880 | 0.887626360070508 | 0.98938732346422 | 0.913930459866037 | FURIN/FMR1/NECTIN2 | 3 | FALSE | FALSE |
| robust_down | BP | GO:0048147 | negative regulation of fibroblast proliferation | 3/1829 | 29/10880 | 0.887626360070508 | 0.98938732346422 | 0.913930459866037 | NUPR1/MORC3/SKI | 3 | FALSE | FALSE |
| robust_down | BP | GO:0070192 | chromosome organization involved in meiotic cell cycle | 3/1829 | 29/10880 | 0.887626360070508 | 0.98938732346422 | 0.913930459866037 | BAG6/NCAPD3/RAD50 | 3 | FALSE | FALSE |
| robust_down | BP | GO:1903580 | positive regulation of ATP metabolic process | 3/1829 | 29/10880 | 0.887626360070508 | 0.98938732346422 | 0.913930459866037 | PID1/ENO1/PSEN1 | 3 | FALSE | FALSE |
| robust_down | BP | GO:0000226 | microtubule cytoskeleton organization | 70/1829 | 471/10880 | 0.889909939976566 | 0.98938732346422 | 0.913930459866037 | GPSM2/TTLL5/STAG1/SPRY2/CNTLN/SSNA1/ZW10/TPP | 70 | FALSE | FALSE |
| robust_down | BP | GO:0006367 | transcription initiation at RNA polymerase II promoter | 22/1829 | 162/10880 | 0.8899909071665 | 0.98938732346422 | 0.913930459866037 | KDM1A/CTNNBIP1/EP300/TAF11/MED8/FOXO1/THRA/T | 22 | FALSE | FALSE |
| robust_down | BP | GO:0001574 | ganglioside biosynthetic process | 1/1829 | 12/10880 | 0.890281655162397 | 0.98938732346422 | 0.913930459866037 | ST6GALNAC3 | 1 | FALSE | FALSE |
| robust_down | BP | GO:0001963 | synaptic transmission, dopaminergic | 1/1829 | 12/10880 | 0.890281655162397 | 0.98938732346422 | 0.913930459866037 | ARRB2 | 1 | FALSE | FALSE |
| robust_down | BP | GO:0002029 | desensitization of G protein-coupled receptor signaling | 1/1829 | 12/10880 | 0.890281655162397 | 0.98938732346422 | 0.913930459866037 | ARRB2 | 1 | FALSE | FALSE |
| robust_down | BP | GO:0002327 | immature B cell differentiation | 1/1829 | 12/10880 | 0.890281655162397 | 0.98938732346422 | 0.913930459866037 | LRRC8A | 1 | FALSE | FALSE |
| robust_down | BP | GO:0002577 | regulation of antigen processing and presentation | 1/1829 | 12/10880 | 0.890281655162397 | 0.98938732346422 | 0.913930459866037 | YTHDF1 | 1 | FALSE | FALSE |
| robust_down | BP | GO:0002717 | positive regulation of natural killer cell mediated immun | 1/1829 | 12/10880 | 0.890281655162397 | 0.98938732346422 | 0.913930459866037 | NECTIN2 | 1 | FALSE | FALSE |
| robust_down | BP | GO:0003174 | mitral valve development | 1/1829 | 12/10880 | 0.890281655162397 | 0.98938732346422 | 0.913930459866037 | NAGLU | 1 | FALSE | FALSE |
| robust_down | BP | GO:0006388 | tRNA splicing, via endonucleolytic cleavage and ligation | 1/1829 | 12/10880 | 0.890281655162397 | 0.98938732346422 | 0.913930459866037 | TSEN2 | 1 | FALSE | FALSE |
| robust_down | BP | GO:0006855 | xenobiotic transmembrane transport | 1/1829 | 12/10880 | 0.890281655162397 | 0.98938732346422 | 0.913930459866037 | ABCC4 | 1 | FALSE | FALSE |
| robust_down | BP | GO:0009214 | cyclic nucleotide catabolic process | 1/1829 | 12/10880 | 0.890281655162397 | 0.98938732346422 | 0.913930459866037 | PDE4A | 1 | FALSE | FALSE |
| robust_down | BP | GO:0009304 | tRNA transcription | 1/1829 | 12/10880 | 0.890281655162397 | 0.98938732346422 | 0.913930459866037 | GTF3C2 | 1 | FALSE | FALSE |
| robust_down | BP | GO:0010002 | cardioblast differentiation | 1/1829 | 12/10880 | 0.890281655162397 | 0.98938732346422 | 0.913930459866037 | RBPJ | 1 | FALSE | FALSE |
| robust_down | BP | GO:0010310 | regulation of hydrogen peroxide metabolic process | 1/1829 | 12/10880 | 0.890281655162397 | 0.98938732346422 | 0.913930459866037 | RAC1 | 1 | FALSE | FALSE |
| robust_down | BP | GO:0010832 | negative regulation of myotube differentiation | 1/1829 | 12/10880 | 0.890281655162397 | 0.98938732346422 | 0.913930459866037 | XBP1 | 1 | FALSE | FALSE |
| robust_down | BP | GO:0010958 | regulation of amino acid import across plasma membran | 1/1829 | 12/10880 | 0.890281655162397 | 0.98938732346422 | 0.913930459866037 | PSEN1 | 1 | FALSE | FALSE |
| robust_down | BP | GO:0010992 | ubiquitin recycling | 1/1829 | 12/10880 | 0.890281655162397 | 0.98938732346422 | 0.913930459866037 | VPS54 | 1 | FALSE | FALSE |
| robust_down | BP | GO:0021692 | cerebellar Purkinje cell layer morphogenesis | 1/1829 | 12/10880 | 0.890281655162397 | 0.98938732346422 | 0.913930459866037 | RORA | 1 | FALSE | FALSE |
| robust_down | BP | GO:0022401 | negative adaptation of signaling pathway | 1/1829 | 12/10880 | 0.890281655162397 | 0.98938732346422 | 0.913930459866037 | ARRB2 | 1 | FALSE | FALSE |
| robust_down | BP | GO:0022410 | circadian sleep/wake cycle process | 1/1829 | 12/10880 | 0.890281655162397 | 0.98938732346422 | 0.913930459866037 | ADA | 1 | FALSE | FALSE |
| robust_down | BP | GO:0023058 | adaptation of signaling pathway | 1/1829 | 12/10880 | 0.890281655162397 | 0.98938732346422 | 0.913930459866037 | ARRB2 | 1 | FALSE | FALSE |
| robust_down | BP | GO:0030174 | regulation of DNA-templated DNA replication initiation | 1/1829 | 12/10880 | 0.890281655162397 | 0.98938732346422 | 0.913930459866037 | CDK2 | 1 | FALSE | FALSE |
| robust_down | BP | GO:0030431 | sleep | 1/1829 | 12/10880 | 0.890281655162397 | 0.98938732346422 | 0.913930459866037 | ADA | 1 | FALSE | FALSE |
| robust_down | BP | GO:0031054 | pre-miRNA processing | 1/1829 | 12/10880 | 0.890281655162397 | 0.98938732346422 | 0.913930459866037 | PRKRA | 1 | FALSE | FALSE |
| robust_down | BP | GO:0031573 | mitotic intra-S DNA damage checkpoint signaling | 1/1829 | 12/10880 | 0.890281655162397 | 0.98938732346422 | 0.913930459866037 | MDC1 | 1 | FALSE | FALSE |
| robust_down | BP | GO:0033151 | V(D)J recombination | 1/1829 | 12/10880 | 0.890281655162397 | 0.98938732346422 | 0.913930459866037 | LIG4 | 1 | FALSE | FALSE |
| robust_down | BP | GO:0035729 | cellular response to hepatocyte growth factor stimulus | 1/1829 | 12/10880 | 0.890281655162397 | 0.98938732346422 | 0.913930459866037 | RELA | 1 | FALSE | FALSE |
| robust_down | BP | GO:0042053 | regulation of dopamine metabolic process | 1/1829 | 12/10880 | 0.890281655162397 | 0.98938732346422 | 0.913930459866037 | NR4A2 | 1 | FALSE | FALSE |
| robust_down | BP | GO:0042403 | thyroid hormone metabolic process | 1/1829 | 12/10880 | 0.890281655162397 | 0.98938732346422 | 0.913930459866037 | TPO | 1 | FALSE | FALSE |
| robust_down | BP | GO:0045217 | cell-cell junction maintenance | 1/1829 | 12/10880 | 0.890281655162397 | 0.98938732346422 | 0.913930459866037 | NLGN2 | 1 | FALSE | FALSE |
| robust_down | BP | GO:0045906 | negative regulation of vasoconstriction | 1/1829 | 12/10880 | 0.890281655162397 | 0.98938732346422 | 0.913930459866037 | MMP2 | 1 | FALSE | FALSE |
| robust_down | BP | GO:0045954 | positive regulation of natural killer cell mediated cytotox | 1/1829 | 12/10880 | 0.890281655162397 | 0.98938732346422 | 0.913930459866037 | NECTIN2 | 1 | FALSE | FALSE |
| robust_down | BP | GO:0046036 | CTP metabolic process | 1/1829 | 12/10880 | 0.890281655162397 | 0.98938732346422 | 0.913930459866037 | UCK1 | 1 | FALSE | FALSE |
| robust_down | BP | GO:0046761 | viral budding from plasma membrane | 1/1829 | 12/10880 | 0.890281655162397 | 0.98938732346422 | 0.913930459866037 | CHMP3 | 1 | FALSE | FALSE |
| robust_down | BP | GO:0048070 | regulation of developmental pigmentation | 1/1829 | 12/10880 | 0.890281655162397 | 0.98938732346422 | 0.913930459866037 | SPNS2 | 1 | FALSE | FALSE |
| robust_down | BP | GO:0051349 | positive regulation of lyase activity | 1/1829 | 12/10880 | 0.890281655162397 | 0.98938732346422 | 0.913930459866037 | CAP1 | 1 | FALSE | FALSE |
| robust_down | BP | GO:0060026 | convergent extension | 1/1829 | 12/10880 | 0.890281655162397 | 0.98938732346422 | 0.913930459866037 | DVL1 | 1 | FALSE | FALSE |
| robust_down | BP | GO:0060749 | mammary gland alveolus development | 1/1829 | 12/10880 | 0.890281655162397 | 0.98938732346422 | 0.913930459866037 | AREG | 1 | FALSE | FALSE |
| robust_down | BP | GO:0060965 | negative regulation of miRNA-mediated gene silencing | 1/1829 | 12/10880 | 0.890281655162397 | 0.98938732346422 | 0.913930459866037 | FMR1 | 1 | FALSE | FALSE |
| robust_down | BP | GO:0061307 | cardiac neural crest cell differentiation involved in hea | 1/1829 | 12/10880 | 0.890281655162397 | 0.98938732346422 | 0.913930459866037 | HES1 | 1 | FALSE | FALSE |
| robust_down | BP | GO:0061308 | cardiac neural crest cell development involved in heart | 1/1829 | 12/10880 | 0.890281655162397 | 0.98938732346422 | 0.913930459866037 | HES1 | 1 | FALSE | FALSE |
| robust_down | BP | GO:0061377 | mammary gland lobule development | 1/1829 | 12/10880 | 0.890281655162397 | 0.98938732346422 | 0.913930459866037 | AREG | 1 | FALSE | FALSE |
| robust_down | BP | GO:0061723 | glycophagy | 1/1829 | 12/10880 | 0.890281655162397 | 0.98938732346422 | 0.913930459866037 | ATG2B | 1 | FALSE | FALSE |
| robust_down | BP | GO:0070212 | protein poly-ADP-ribosylation | 1/1829 | 12/10880 | 0.890281655162397 | 0.98938732346422 | 0.913930459866037 | TNKS2 | 1 | FALSE | FALSE |
| robust_down | BP | GO:0070243 | regulation of thymocyte apoptotic process | 1/1829 | 12/10880 | 0.890281655162397 | 0.98938732346422 | 0.913930459866037 | ADA | 1 | FALSE | FALSE |
| robust_down | BP | GO:0071166 | ribonucleoprotein complex localization | 1/1829 | 12/10880 | 0.890281655162397 | 0.98938732346422 | 0.913930459866037 | THOC2 | 1 | FALSE | FALSE |
| robust_down | BP | GO:0071493 | cellular response to UV-B | 1/1829 | 12/10880 | 0.890281655162397 | 0.98938732346422 | 0.913930459866037 | HYAL2 | 1 | FALSE | FALSE |
| robust_down | BP | GO:0071880 | adenylate cyclase-activating adrenergic receptor signali | 1/1829 | 12/10880 | 0.890281655162397 | 0.98938732346422 | 0.913930459866037 | ADCY9 | 1 | FALSE | FALSE |

| set | ONTOLOGY | ID | Description | GeneRatio | BgRatio | pvalue | p.adjust | qvalue | geneID | Count | contains_NPPA | contains_NPPB |
|---|---|---|---|---|---|---|---|---|---|---|---|---|
| robust_down | BP | GO:0090026 | positive regulation of monocyte chemotaxis | 1/1829 | 12/10880 | 0.890281655162397 | 0.98938732346422 | 0.913930459866037 | CREB3 | 1 | FALSE | FALSE |
| robust_down | BP | GO:0097212 | lysosomal membrane organization | 1/1829 | 12/10880 | 0.890281655162397 | 0.98938732346422 | 0.913930459866037 | CHMP3 | 1 | FALSE | FALSE |
| robust_down | BP | GO:0097254 | renal tubular secretion | 1/1829 | 12/10880 | 0.890281655162397 | 0.98938732346422 | 0.913930459866037 | AGTR1 | 1 | FALSE | FALSE |
| robust_down | BP | GO:0097576 | vacuole fusion | 1/1829 | 12/10880 | 0.890281655162397 | 0.98938732346422 | 0.913930459866037 | CHMP3 | 1 | FALSE | FALSE |
| robust_down | BP | GO:0120305 | regulation of pigmentation | 1/1829 | 12/10880 | 0.890281655162397 | 0.98938732346422 | 0.913930459866037 | SPNS2 | 1 | FALSE | FALSE |
| robust_down | BP | GO:0150011 | regulation of neuron projection arborization | 1/1829 | 12/10880 | 0.890281655162397 | 0.98938732346422 | 0.913930459866037 | DVL1 | 1 | FALSE | FALSE |
| robust_down | BP | GO:1900272 | negative regulation of long-term synaptic potentiation | 1/1829 | 12/10880 | 0.890281655162397 | 0.98938732346422 | 0.913930459866037 | FAM107A | 1 | FALSE | FALSE |
| robust_down | BP | GO:1900424 | regulation of defense response to bacterium | 1/1829 | 12/10880 | 0.890281655162397 | 0.98938732346422 | 0.913930459866037 | MMRN2 | 1 | FALSE | FALSE |
| robust_down | BP | GO:1901525 | negative regulation of mitophagy | 1/1829 | 12/10880 | 0.890281655162397 | 0.98938732346422 | 0.913930459866037 | PPTC7 | 1 | FALSE | FALSE |
| robust_down | BP | GO:1901836 | regulation of transcription of nucleolar large rRNA by R | 1/1829 | 12/10880 | 0.890281655162397 | 0.98938732346422 | 0.913930459866037 | DEDD | 1 | FALSE | FALSE |
| robust_down | BP | GO:1903147 | negative regulation of autophagy of mitochondrion | 1/1829 | 12/10880 | 0.890281655162397 | 0.98938732346422 | 0.913930459866037 | PPTC7 | 1 | FALSE | FALSE |
| robust_down | BP | GO:1903671 | negative regulation of sprouting angiogenesis | 1/1829 | 12/10880 | 0.890281655162397 | 0.98938732346422 | 0.913930459866037 | PIK3CB | 1 | FALSE | FALSE |
| robust_down | BP | GO:1903789 | regulation of amino acid transmembrane transport | 1/1829 | 12/10880 | 0.890281655162397 | 0.98938732346422 | 0.913930459866037 | PSEN1 | 1 | FALSE | FALSE |
| robust_down | BP | GO:1903798 | regulation of miRNA processing | 1/1829 | 12/10880 | 0.890281655162397 | 0.98938732346422 | 0.913930459866037 | RIPK1 | 1 | FALSE | FALSE |
| robust_down | BP | GO:1905209 | positive regulation of cardiocyte differentiation | 1/1829 | 12/10880 | 0.890281655162397 | 0.98938732346422 | 0.913930459866037 | ARRB2 | 1 | FALSE | FALSE |
| robust_down | BP | GO:1990253 | cellular response to leucine starvation | 1/1829 | 12/10880 | 0.890281655162397 | 0.98938732346422 | 0.913930459866037 | ATF4 | 1 | FALSE | FALSE |
| robust_down | BP | GO:0000303 | response to superoxide | 2/1829 | 21/10880 | 0.89031843567599 | 0.98938732346422 | 0.913930459866037 | FBLN5/CD36 | 2 | FALSE | FALSE |
| robust_down | BP | GO:0002701 | negative regulation of production of molecular mediato | 2/1829 | 21/10880 | 0.89031843567599 | 0.98938732346422 | 0.913930459866037 | AXL/BCL6 | 2 | FALSE | FALSE |
| robust_down | BP | GO:0002862 | negative regulation of inflammatory response to antigen | 2/1829 | 21/10880 | 0.89031843567599 | 0.98938732346422 | 0.913930459866037 | FURIN/YES1 | 2 | FALSE | FALSE |
| robust_down | BP | GO:0006304 | DNA modification | 2/1829 | 21/10880 | 0.89031843567599 | 0.98938732346422 | 0.913930459866037 | EXOSC6/MBD4 | 2 | FALSE | FALSE |
| robust_down | BP | GO:0006882 | intracellular zinc ion homeostasis | 2/1829 | 21/10880 | 0.89031843567599 | 0.98938732346422 | 0.913930459866037 | SLC1A1/MT1E | 2 | FALSE | FALSE |
| robust_down | BP | GO:0015919 | peroxisomal membrane transport | 2/1829 | 21/10880 | 0.89031843567599 | 0.98938732346422 | 0.913930459866037 | LONP2/RAB8B | 2 | FALSE | FALSE |
| robust_down | BP | GO:0032091 | negative regulation of protein binding | 2/1829 | 21/10880 | 0.89031843567599 | 0.98938732346422 | 0.913930459866037 | RACK1/ADAM15 | 2 | FALSE | FALSE |
| robust_down | BP | GO:0032369 | negative regulation of lipid transport | 2/1829 | 21/10880 | 0.89031843567599 | 0.98938732346422 | 0.913930459866037 | IRS2/NFKBIA | 2 | FALSE | FALSE |
| robust_down | BP | GO:0034244 | negative regulation of transcription elongation by RNA p | 2/1829 | 21/10880 | 0.89031843567599 | 0.98938732346422 | 0.913930459866037 | HNRNPU/HEXIM1 | 2 | FALSE | FALSE |
| robust_down | BP | GO:0036344 | platelet morphogenesis | 2/1829 | 21/10880 | 0.89031843567599 | 0.98938732346422 | 0.913930459866037 | ZNF385A/EP300 | 2 | FALSE | FALSE |
| robust_down | BP | GO:0043574 | peroxisomal transport | 2/1829 | 21/10880 | 0.89031843567599 | 0.98938732346422 | 0.913930459866037 | LONP2/RAB8B | 2 | FALSE | FALSE |
| robust_down | BP | GO:0045662 | negative regulation of myoblast differentiation | 2/1829 | 21/10880 | 0.89031843567599 | 0.98938732346422 | 0.913930459866037 | TBX3/ID3 | 2 | FALSE | FALSE |
| robust_down | BP | GO:0046457 | prostanoid biosynthetic process | 2/1829 | 21/10880 | 0.89031843567599 | 0.98938732346422 | 0.913930459866037 | SIRT1/AKR1C3 | 2 | FALSE | FALSE |
| robust_down | BP | GO:0060402 | calcium ion transport into cytosol | 2/1829 | 21/10880 | 0.89031843567599 | 0.98938732346422 | 0.913930459866037 | JPH1/RYR2 | 2 | FALSE | FALSE |
| robust_down | BP | GO:0070168 | negative regulation of biomineral tissue development | 2/1829 | 21/10880 | 0.89031843567599 | 0.98938732346422 | 0.913930459866037 | RFLNB/SRGN | 2 | FALSE | FALSE |
| robust_down | BP | GO:0071378 | cellular response to growth hormone stimulus | 2/1829 | 21/10880 | 0.89031843567599 | 0.98938732346422 | 0.913930459866037 | STAT6/PTK2 | 2 | FALSE | FALSE |
| robust_down | BP | GO:0090128 | regulation of synapse maturation | 2/1829 | 21/10880 | 0.89031843567599 | 0.98938732346422 | 0.913930459866037 | NFATC4/YWHAZ | 2 | FALSE | FALSE |
| robust_down | BP | GO:0099174 | regulation of presynapse organization | 2/1829 | 21/10880 | 0.89031843567599 | 0.98938732346422 | 0.913930459866037 | NLGN2/CBLN1 | 2 | FALSE | FALSE |
| robust_down | BP | GO:0008089 | anterograde axonal transport | 4/1829 | 37/10880 | 0.890355497303818 | 0.98938732346422 | 0.913930459866037 | SYBU/AP3S2/ARL8A/KIF5C | 4 | FALSE | FALSE |
| robust_down | BP | GO:0009066 | aspartate family amino acid metabolic process | 4/1829 | 37/10880 | 0.890355497303818 | 0.98938732346422 | 0.913930459866037 | ATF4/MTHFR/GOT1/MTHFD1 | 4 | FALSE | FALSE |
| robust_down | BP | GO:0032964 | collagen biosynthetic process | 4/1829 | 37/10880 | 0.890355497303818 | 0.98938732346422 | 0.913930459866037 | KLF15/ERRFI1/GOT1/RGCC | 4 | FALSE | FALSE |
| robust_down | BP | GO:0070098 | chemokine-mediated signaling pathway | 4/1829 | 37/10880 | 0.890355497303818 | 0.98938732346422 | 0.913930459866037 | ACKR1/CMKLR1/ITCH/CCL2 | 4 | FALSE | FALSE |
| robust_down | BP | GO:0030490 | maturation of SSU-rRNA | 6/1829 | 52/10880 | 0.890702345438143 | 0.98938732346422 | 0.913930459866037 | DHX37/TBL3/IMP4/RCL1/NGDN/RRS1 | 6 | FALSE | FALSE |
| robust_down | BP | GO:0043470 | regulation of carbohydrate catabolic process | 6/1829 | 52/10880 | 0.890702345438143 | 0.98938732346422 | 0.913930459866037 | NUPR1/EP300/PSEN1/GSK3A/JMJD8/GIT1 | 6 | FALSE | FALSE |
| robust_down | BP | GO:1905515 | non-motile cilium assembly | 6/1829 | 52/10880 | 0.890702345438143 | 0.98938732346422 | 0.913930459866037 | CEP250/BBS7/IFT122/IFT140/PCM1/CEP350 | 6 | FALSE | FALSE |
| robust_down | BP | GO:0006900 | vesicle budding from membrane | 10/1829 | 81/10880 | 0.89415591623003 | 0.98938732346422 | 0.913930459866037 | PREB/ANXA2/AP3S2/SEC24C/TBC1D20/SEC23B/MIA3/FN | 10 | FALSE | FALSE |
| robust_down | BP | GO:0031123 | RNA 3'-end processing | 10/1829 | 81/10880 | 0.89415591623003 | 0.98938732346422 | 0.913930459866037 | SSU72/INTS1/WDR33/INTS6/EXOSC6/INTS12/FBL/REXO | 10 | FALSE | FALSE |
| robust_down | BP | GO:0030520 | estrogen receptor signaling pathway | 5/1829 | 45/10880 | 0.895237858176389 | 0.98938732346422 | 0.913930459866037 | NCOA1/KMT2D/DDX5/UBA5/KANK2 | 5 | FALSE | FALSE |
| robust_down | BP | GO:0007006 | mitochondrial membrane organization | 13/1829 | 102/10880 | 0.895305777495205 | 0.98938732346422 | 0.913930459866037 | MTCH1/TOMM40/SLC25A4/BNIP3L/CLN8/TMEM11/TIM | 13 | FALSE | FALSE |
| robust_down | BP | GO:0009154 | purine ribonucleotide catabolic process | 14/1829 | 109/10880 | 0.89624928363936 | 0.98938732346422 | 0.913930459866037 | NUPR1/EP300/ADA/ENO1/NUDT4/PDE4A/FOXK2/PSEN1 | 14 | FALSE | FALSE |
| robust_down | BP | GO:0038202 | TORC1 signaling | 14/1829 | 109/10880 | 0.89624928363936 | 0.98938732346422 | 0.913930459866037 | EP300/RPS6KA5/SZT2/DEPTOR/NPC1/RHEB/CASTOR2/Y | 14 | FALSE | FALSE |
| robust_down | BP | GO:0006195 | purine nucleotide catabolic process | 15/1829 | 116/10880 | 0.897374315924496 | 0.98938732346422 | 0.913930459866037 | NUPR1/EP300/ADA/ENO1/NUDT4/PDE4A/FOXK2/PSEN1 | 15 | FALSE | FALSE |
| robust_down | BP | GO:0050684 | regulation of mRNA processing | 15/1829 | 116/10880 | 0.897374315924496 | 0.98938732346422 | 0.913930459866037 | PTBP1/PUF60/RBM19/NPM1/SLTM/HNRNPK/FMR1/DHX | 15 | FALSE | FALSE |
| robust_down | BP | GO:0044774 | mitotic DNA integrity checkpoint signaling | 7/1829 | 60/10880 | 0.89776830111951 | 0.98938732346422 | 0.913930459866037 | FOXO4/FOXN3/CDK2/RINT1/MBTPS1/RFWD3/MDC1 | 7 | FALSE | FALSE |
| robust_down | BP | GO:0048477 | oogenesis | 7/1829 | 60/10880 | 0.89776830111951 | 0.98938732346422 | 0.913930459866037 | MARF1/PAQR5/YTHDC2/NPR2/KMT2D/FOXO3/TAF4B | 7 | FALSE | FALSE |
| robust_down | BP | GO:0008543 | fibroblast growth factor receptor signaling pathway | 6/1829 | 53/10880 | 0.900960255572166 | 0.98938732346422 | 0.913930459866037 | SPRY2/RHOD/SOS1/FAM20C/KIF16B/IQGAP1 | 6 | FALSE | FALSE |
| robust_down | BP | GO:0032387 | negative regulation of intracellular transport | 6/1829 | 53/10880 | 0.900960255572166 | 0.98938732346422 | 0.913930459866037 | APOD/NUP153/DDX39A/NFKBIA/RANGAP1/CD36 | 6 | FALSE | FALSE |
| robust_down | BP | GO:0034766 | negative regulation of monoatomic ion transmembrane | 6/1829 | 53/10880 | 0.900960255572166 | 0.98938732346422 | 0.913930459866037 | PPP3CA/OSR1/FMR1/PRKCE/YWHAE/SESTD1 | 6 | FALSE | FALSE |
| robust_down | BP | GO:0021575 | hindbrain morphogenesis | 3/1829 | 30/10880 | 0.901020532085122 | 0.98938732346422 | 0.913930459866037 | HES1/RORA/CBLN1 | 3 | FALSE | FALSE |
| robust_down | BP | GO:0035825 | homologous recombination | 3/1829 | 30/10880 | 0.901020532085122 | 0.98938732346422 | 0.913930459866037 | RBBP8/RAD50/UBR2 | 3 | FALSE | FALSE |
| robust_down | BP | GO:0045981 | positive regulation of nucleotide metabolic process | 3/1829 | 30/10880 | 0.901020532085122 | 0.98938732346422 | 0.913930459866037 | PID1/ENO1/PSEN1 | 3 | FALSE | FALSE |
| robust_down | BP | GO:0061844 | antimicrobial humoral immune response mediated by an | 3/1829 | 30/10880 | 0.901020532085122 | 0.98938732346422 | 0.913930459866037 | CXCL2/RNASE6/CCL2 | 3 | FALSE | FALSE |
| robust_down | BP | GO:0070302 | regulation of stress-activated protein kinase signaling c | 3/1829 | 30/10880 | 0.901020532085122 | 0.98938732346422 | 0.913930459866037 | FOXO1/TLR4/PPIA | 3 | FALSE | FALSE |
| robust_down | BP | GO:0099022 | vesicle tethering | 3/1829 | 30/10880 | 0.901020532085122 | 0.98938732346422 | 0.913930459866037 | NAGLU/EXOC3/FAM91A1 | 3 | FALSE | FALSE |
| robust_down | BP | GO:1900544 | positive regulation of purine nucleotide metabolic proce | 3/1829 | 30/10880 | 0.901020532085122 | 0.98938732346422 | 0.913930459866037 | PID1/ENO1/PSEN1 | 3 | FALSE | FALSE |
| robust_down | BP | GO:0140013 | meiotic nuclear division | 11/1829 | 89/10880 | 0.902133136192471 | 0.98938732346422 | 0.913930459866037 | RAD1/MARF1/FOXJ2/BAG6/SLC2A8/MSX1/NPR2/MASTL | 11 | FALSE | FALSE |

| set | ONTOLOGY | ID | Description | GeneRatio | BgRatio | pvalue | p.adjust | qvalue | geneID | Count | contains_NPPA | contains_NPPB |
| --- | --- | --- | --- | --- | --- | --- | --- | --- | --- | --- | --- | --- |
| robust_down | BP | GO:0000387 | spliceosomal snRNP assembly | 4/1829 | 38/10880 | 0.902234430727808 | 0.98938732346422 | 0.913930459866037 | PRPF8/SART1/TSSC4/AAR2 | 4 | FALSE | FALSE |
| robust_down | BP | GO:0071711 | basement membrane organization | 4/1829 | 38/10880 | 0.902234430727808 | 0.98938732346422 | 0.913930459866037 | LAMB1/LARGE1/LAMC1/LAMA2 | 4 | FALSE | FALSE |
| robust_down | BP | GO:0099084 | postsynaptic specialization organization | 4/1829 | 38/10880 | 0.902234430727808 | 0.98938732346422 | 0.913930459866037 | NLGN2/PTPRS/CBLN1/GIT1 | 4 | FALSE | FALSE |
| robust_down | BP | GO:0141156 | cAMP/PKA signal transduction | 4/1829 | 38/10880 | 0.902234430727808 | 0.98938732346422 | 0.913930459866037 | LPAR1/PDE1B/PDE4A/PRKAR2A | 4 | FALSE | FALSE |
| robust_down | BP | GO:0000077 | DNA damage checkpoint signaling | 12/1829 | 96/10880 | 0.902256627540896 | 0.98938732346422 | 0.913930459866037 | RAD1/FOXO4/FOXN3/DOT1L/CDK2/RINT1/MBTPS1/RFW | 12 | FALSE | FALSE |
| robust_down | BP | GO:0048024 | regulation of mRNA splicing, via spliceosome | 12/1829 | 96/10880 | 0.902256627540896 | 0.98938732346422 | 0.913930459866037 | PTBP1/PUF60/RBM19/NPM1/HNRNPK/FMR1/PRDX6/HN | 12 | FALSE | FALSE |
| robust_down | BP | GO:0006096 | glycolytic process | 10/1829 | 82/10880 | 0.90240484104296 | 0.98938732346422 | 0.913930459866037 | NUPR1/EP300/ENO1/FOXK2/PSEN1/FOXK1/GALK1/OGD | 10 | FALSE | FALSE |
| robust_down | BP | GO:1903169 | regulation of calcium ion transmembrane transport | 13/1829 | 103/10880 | 0.902690218315757 | 0.98938732346422 | 0.913930459866037 | PPP3CA/NGF/FMR1/PDPK1/JPH1/F2RL3/PRKCE/G6PD/Y | 13 | FALSE | FALSE |
| robust_down | BP | GO:0019882 | antigen processing and presentation | 9/1829 | 75/10880 | 0.903184015265317 | 0.98938732346422 | 0.913930459866037 | ICAM1/CTSH/YTHDF1/AZGP1/RAB8B/RAB32/RFTN1/PDI | 9 | FALSE | FALSE |
| robust_down | BP | GO:0048813 | dendrite morphogenesis | 14/1829 | 110/10880 | 0.903368431290059 | 0.98938732346422 | 0.913930459866037 | PARP6/BAIAP2/LZTS3/DVL1/PPP3CA/ANKRD27/DBN1/R | 14 | FALSE | FALSE |
| robust_down | BP | GO:0055117 | regulation of cardiac muscle contraction | 8/1829 | 68/10880 | 0.904621385487746 | 0.98938732346422 | 0.913930459866037 | JUP/AKAP9/ZC3H12A/ATP2A2/DSG2/JPH1/DSP/RYR2 | 8 | FALSE | FALSE |
| robust_down | BP | GO:0000305 | response to oxygen radical | 2/1829 | 22/10880 | 0.905267303916735 | 0.98938732346422 | 0.913930459866037 | FBLN5/CD36 | 2 | FALSE | FALSE |
| robust_down | BP | GO:0002418 | immune response to tumor cell | 2/1829 | 22/10880 | 0.905267303916735 | 0.98938732346422 | 0.913930459866037 | ADAM15/NECTIN2 | 2 | FALSE | FALSE |
| robust_down | BP | GO:0009083 | branched-chain amino acid catabolic process | 2/1829 | 22/10880 | 0.905267303916735 | 0.98938732346422 | 0.913930459866037 | BCAT1/BCKDHB | 2 | FALSE | FALSE |
| robust_down | BP | GO:0010039 | response to iron ion | 2/1829 | 22/10880 | 0.905267303916735 | 0.98938732346422 | 0.913930459866037 | G6PD/SLC11A2 | 2 | FALSE | FALSE |
| robust_down | BP | GO:0010667 | negative regulation of cardiac muscle cell apoptotic proc | 2/1829 | 22/10880 | 0.905267303916735 | 0.98938732346422 | 0.913930459866037 | NUPR1/PDPK1 | 2 | FALSE | FALSE |
| robust_down | BP | GO:0030150 | protein import into mitochondrial matrix | 2/1829 | 22/10880 | 0.905267303916735 | 0.98938732346422 | 0.913930459866037 | TOMM40/TIMM50 | 2 | FALSE | FALSE |
| robust_down | BP | GO:0032733 | positive regulation of interleukin-10 production | 2/1829 | 22/10880 | 0.905267303916735 | 0.98938732346422 | 0.913930459866037 | BCL3/TLR4 | 2 | FALSE | FALSE |
| robust_down | BP | GO:0032892 | positive regulation of organic acid transport | 2/1829 | 22/10880 | 0.905267303916735 | 0.98938732346422 | 0.913930459866037 | ACSL1/PSEN1 | 2 | FALSE | FALSE |
| robust_down | BP | GO:0033962 | P-body assembly | 2/1829 | 22/10880 | 0.905267303916735 | 0.98938732346422 | 0.913930459866037 | PATL1/DYNC1H1 | 2 | FALSE | FALSE |
| robust_down | BP | GO:0034249 | negative regulation of amide metabolic process | 2/1829 | 22/10880 | 0.905267303916735 | 0.98938732346422 | 0.913930459866037 | ORMDL2/SPON1 | 2 | FALSE | FALSE |
| robust_down | BP | GO:0035774 | positive regulation of insulin secretion involved in cellu | 2/1829 | 22/10880 | 0.905267303916735 | 0.98938732346422 | 0.913930459866037 | SYBU/RAC1 | 2 | FALSE | FALSE |
| robust_down | BP | GO:0046006 | regulation of activated T cell proliferation | 2/1829 | 22/10880 | 0.905267303916735 | 0.98938732346422 | 0.913930459866037 | LRRC32/PPP3CA | 2 | FALSE | FALSE |
| robust_down | BP | GO:0046755 | viral budding | 2/1829 | 22/10880 | 0.905267303916735 | 0.98938732346422 | 0.913930459866037 | VPS37C/CHMP3 | 2 | FALSE | FALSE |
| robust_down | BP | GO:0048026 | positive regulation of mRNA splicing, via spliceosome | 2/1829 | 22/10880 | 0.905267303916735 | 0.98938732346422 | 0.913930459866037 | PRDX6/RBMXL1 | 2 | FALSE | FALSE |
| robust_down | BP | GO:0048207 | vesicle targeting, rough ER to cis-Golgi | 2/1829 | 22/10880 | 0.905267303916735 | 0.98938732346422 | 0.913930459866037 | PREB/SEC16A | 2 | FALSE | FALSE |
| robust_down | BP | GO:0048208 | COPII vesicle coating | 2/1829 | 22/10880 | 0.905267303916735 | 0.98938732346422 | 0.913930459866037 | PREB/SEC16A | 2 | FALSE | FALSE |
| robust_down | BP | GO:0052372 | modulation by symbiont of entry into host | 2/1829 | 22/10880 | 0.905267303916735 | 0.98938732346422 | 0.913930459866037 | FURIN/NECTIN2 | 2 | FALSE | FALSE |
| robust_down | BP | GO:0070129 | regulation of mitochondrial translation | 2/1829 | 22/10880 | 0.905267303916735 | 0.98938732346422 | 0.913930459866037 | ALKBH1/LRPPRC | 2 | FALSE | FALSE |
| robust_down | BP | GO:0099558 | maintenance of synapse structure | 2/1829 | 22/10880 | 0.905267303916735 | 0.98938732346422 | 0.913930459866037 | CBLN1/GIT1 | 2 | FALSE | FALSE |
| robust_down | BP | GO:1901099 | negative regulation of signal transduction in absence of | 2/1829 | 22/10880 | 0.905267303916735 | 0.98938732346422 | 0.913930459866037 | KLF4/RIPK1 | 2 | FALSE | FALSE |
| robust_down | BP | GO:1990166 | protein localization to site of double-strand break | 2/1829 | 22/10880 | 0.905267303916735 | 0.98938732346422 | 0.913930459866037 | MDC1/TP53BP1 | 2 | FALSE | FALSE |
| robust_down | BP | GO:2001032 | regulation of double-strand break repair via nonhomolog | 2/1829 | 22/10880 | 0.905267303916735 | 0.98938732346422 | 0.913930459866037 | RIF1/MAD2L2 | 2 | FALSE | FALSE |
| robust_down | BP | GO:2001240 | negative regulation of extrinsic apoptotic signaling path | 2/1829 | 22/10880 | 0.905267303916735 | 0.98938732346422 | 0.913930459866037 | KLF4/RIPK1 | 2 | FALSE | FALSE |
| robust_down | BP | GO:0043410 | positive regulation of MAPK cascade | 42/1829 | 296/10880 | 0.905668635077675 | 0.98938732346422 | 0.913930459866037 | LTBR/SPRY2/EGFR/SASH1/ICAM1/LPAR1/AKAP12/TEK/ | 42 | FALSE | FALSE |
| robust_down | BP | GO:0060997 | dendritic spine morphogenesis | 5/1829 | 46/10880 | 0.905792911124482 | 0.98938732346422 | 0.913930459866037 | BAIAP2/LZTS3/DVL1/DBN1/ARHGAP44 | 5 | FALSE | FALSE |
| robust_down | BP | GO:0070231 | T cell apoptotic process | 5/1829 | 46/10880 | 0.905792911124482 | 0.98938732346422 | 0.913930459866037 | RIPK1/ADA/BCL3/BCL10/TSC22D3 | 5 | FALSE | FALSE |
| robust_down | BP | GO:2000027 | regulation of animal organ morphogenesis | 5/1829 | 46/10880 | 0.905792911124482 | 0.98938732346422 | 0.913930459866037 | CSF1/LGR4/APCDD1/BMP2/MSX1 | 5 | FALSE | FALSE |
| robust_down | BP | GO:0043161 | proteasome-mediated ubiquitin-dependent protein cata | 64/1829 | 438/10880 | 0.908607179304225 | 0.98938732346422 | 0.913930459866037 | PSMA7/RACK1/KBTBD2/BIRC2/RXRA/UFD1/FOXO4/KEA | 64 | FALSE | FALSE |
| robust_down | BP | GO:0000394 | RNA splicing, via endonucleolytic cleavage and ligation | 1/1829 | 13/10880 | 0.908746400534864 | 0.98938732346422 | 0.913930459866037 | TSEN2 | 1 | FALSE | FALSE |
| robust_down | BP | GO:0002438 | acute inflammatory response to antigenic stimulus | 1/1829 | 13/10880 | 0.908746400534864 | 0.98938732346422 | 0.913930459866037 | C3 | 1 | FALSE | FALSE |
| robust_down | BP | GO:0009263 | deoxyribonucleotide biosynthetic process | 1/1829 | 13/10880 | 0.908746400534864 | 0.98938732346422 | 0.913930459866037 | SHMT1 | 1 | FALSE | FALSE |
| robust_down | BP | GO:0009265 | 2'-deoxyribonucleotide biosynthetic process | 1/1829 | 13/10880 | 0.908746400534864 | 0.98938732346422 | 0.913930459866037 | SHMT1 | 1 | FALSE | FALSE |
| robust_down | BP | GO:0009651 | response to salt stress | 1/1829 | 13/10880 | 0.908746400534864 | 0.98938732346422 | 0.913930459866037 | ABCB1 | 1 | FALSE | FALSE |
| robust_down | BP | GO:0019896 | axonal transport of mitochondrion | 1/1829 | 13/10880 | 0.908746400534864 | 0.98938732346422 | 0.913930459866037 | SYBU | 1 | FALSE | FALSE |
| robust_down | BP | GO:0021854 | hypothalamus development | 1/1829 | 13/10880 | 0.908746400534864 | 0.98938732346422 | 0.913930459866037 | NCOA1 | 1 | FALSE | FALSE |
| robust_down | BP | GO:0030575 | nuclear body organization | 1/1829 | 13/10880 | 0.908746400534864 | 0.98938732346422 | 0.913930459866037 | ZPR1 | 1 | FALSE | FALSE |
| robust_down | BP | GO:0031115 | negative regulation of microtubule polymerization | 1/1829 | 13/10880 | 0.908746400534864 | 0.98938732346422 | 0.913930459866037 | TUBB4A | 1 | FALSE | FALSE |
| robust_down | BP | GO:0033145 | positive regulation of intracellular steroid hormone rec | 1/1829 | 13/10880 | 0.908746400534864 | 0.98938732346422 | 0.913930459866037 | KMT2D | 1 | FALSE | FALSE |
| robust_down | BP | GO:0033147 | negative regulation of intracellular estrogen receptor si | 1/1829 | 13/10880 | 0.908746400534864 | 0.98938732346422 | 0.913930459866037 | KANK2 | 1 | FALSE | FALSE |
| robust_down | BP | GO:0033630 | positive regulation of cell adhesion mediated by integrin | 1/1829 | 13/10880 | 0.908746400534864 | 0.98938732346422 | 0.913930459866037 | NCKAP1L | 1 | FALSE | FALSE |
| robust_down | BP | GO:0035728 | response to hepatocyte growth factor | 1/1829 | 13/10880 | 0.908746400534864 | 0.98938732346422 | 0.913930459866037 | RELA | 1 | FALSE | FALSE |
| robust_down | BP | GO:0036376 | sodium ion export across plasma membrane | 1/1829 | 13/10880 | 0.908746400534864 | 0.98938732346422 | 0.913930459866037 | ATP1A1 | 1 | FALSE | FALSE |
| robust_down | BP | GO:0042069 | regulation of catecholamine metabolic process | 1/1829 | 13/10880 | 0.908746400534864 | 0.98938732346422 | 0.913930459866037 | NR4A2 | 1 | FALSE | FALSE |
| robust_down | BP | GO:0042339 | keratan sulfate proteoglycan metabolic process | 1/1829 | 13/10880 | 0.908746400534864 | 0.98938732346422 | 0.913930459866037 | B3GNT7 | 1 | FALSE | FALSE |
| robust_down | BP | GO:0042509 | regulation of tyrosine phosphorylation of STAT protein | 1/1829 | 13/10880 | 0.908746400534864 | 0.98938732346422 | 0.913930459866037 | HES1 | 1 | FALSE | FALSE |
| robust_down | BP | GO:0042983 | amyloid precursor protein biosynthetic process | 1/1829 | 13/10880 | 0.908746400534864 | 0.98938732346422 | 0.913930459866037 | SOAT1 | 1 | FALSE | FALSE |
| robust_down | BP | GO:0042984 | regulation of amyloid precursor protein biosynthetic pro | 1/1829 | 13/10880 | 0.908746400534864 | 0.98938732346422 | 0.913930459866037 | SOAT1 | 1 | FALSE | FALSE |
| robust_down | BP | GO:0045844 | positive regulation of striated muscle tissue developmen | 1/1829 | 13/10880 | 0.908746400534864 | 0.98938732346422 | 0.913930459866037 | NACA | 1 | FALSE | FALSE |
| robust_down | BP | GO:0046385 | deoxyribose phosphate biosynthetic process | 1/1829 | 13/10880 | 0.908746400534864 | 0.98938732346422 | 0.913930459866037 | SHMT1 | 1 | FALSE | FALSE |
| robust_down | BP | GO:0046598 | positive regulation of viral entry into host cell | 1/1829 | 13/10880 | 0.908746400534864 | 0.98938732346422 | 0.913930459866037 | FURIN | 1 | FALSE | FALSE |
| robust_down | BP | GO:0046753 | non-lytic viral release | 1/1829 | 13/10880 | 0.908746400534864 | 0.98938732346422 | 0.913930459866037 | CHMP3 | 1 | FALSE | FALSE |

| set | ONTOLOGY | ID | Description | GeneRatio | BgRatio | pvalue | p.adjust | qvalue | geneID | Count | contains_NPPA | contains_NPPB |
|---|---|---|---|---|---|---|---|---|---|---|---|---|
| robust_down | BP | GO:0048266 | behavioral response to pain | 1/1829 | 13/10880 | 0.908746400534864 | 0.98938732346422 | 0.913930459866037 | SCN3A | 1 | FALSE | FALSE |
| robust_down | BP | GO:0048532 | anatomical structure arrangement | 1/1829 | 13/10880 | 0.908746400534864 | 0.98938732346422 | 0.913930459866037 | RAC1 | 1 | FALSE | FALSE |
| robust_down | BP | GO:0048636 | positive regulation of muscle organ development | 1/1829 | 13/10880 | 0.908746400534864 | 0.98938732346422 | 0.913930459866037 | NACA | 1 | FALSE | FALSE |
| robust_down | BP | GO:0048841 | regulation of axon extension involved in axon guidance | 1/1829 | 13/10880 | 0.908746400534864 | 0.98938732346422 | 0.913930459866037 | MEGF8 | 1 | FALSE | FALSE |
| robust_down | BP | GO:0060149 | negative regulation of post-transcriptional gene silencin | 1/1829 | 13/10880 | 0.908746400534864 | 0.98938732346422 | 0.913930459866037 | FMR1 | 1 | FALSE | FALSE |
| robust_down | BP | GO:0060340 | positive regulation of type I interferon-mediated signal | 1/1829 | 13/10880 | 0.908746400534864 | 0.98938732346422 | 0.913930459866037 | MAVS | 1 | FALSE | FALSE |
| robust_down | BP | GO:0060397 | growth hormone receptor signaling pathway via JAK-STA | 1/1829 | 13/10880 | 0.908746400534864 | 0.98938732346422 | 0.913930459866037 | STAT6 | 1 | FALSE | FALSE |
| robust_down | BP | GO:0060967 | negative regulation of gene silencing by regulatory ncRN | 1/1829 | 13/10880 | 0.908746400534864 | 0.98938732346422 | 0.913930459866037 | FMR1 | 1 | FALSE | FALSE |
| robust_down | BP | GO:0071211 | protein targeting to vacuole involved in autophagy | 1/1829 | 13/10880 | 0.908746400534864 | 0.98938732346422 | 0.913930459866037 | KCMF1 | 1 | FALSE | FALSE |
| robust_down | BP | GO:0071871 | response to epinephrine | 1/1829 | 13/10880 | 0.908746400534864 | 0.98938732346422 | 0.913930459866037 | RYR2 | 1 | FALSE | FALSE |
| robust_down | BP | GO:0075294 | positive regulation by symbiont of entry into host | 1/1829 | 13/10880 | 0.908746400534864 | 0.98938732346422 | 0.913930459866037 | FURIN | 1 | FALSE | FALSE |
| robust_down | BP | GO:0090646 | mitochondrial tRNA processing | 1/1829 | 13/10880 | 0.908746400534864 | 0.98938732346422 | 0.913930459866037 | MTO1 | 1 | FALSE | FALSE |
| robust_down | BP | GO:0098883 | synapse pruning | 1/1829 | 13/10880 | 0.908746400534864 | 0.98938732346422 | 0.913930459866037 | C3 | 1 | FALSE | FALSE |
| robust_down | BP | GO:0140627 | ubiquitin-dependent protein catabolic process via the C | 1/1829 | 13/10880 | 0.908746400534864 | 0.98938732346422 | 0.913930459866037 | DCAF12 | 1 | FALSE | FALSE |
| robust_down | BP | GO:0160049 | negative regulation of cGAS/STING signaling pathway | 1/1829 | 13/10880 | 0.908746400534864 | 0.98938732346422 | 0.913930459866037 | SMPDL3A | 1 | FALSE | FALSE |
| robust_down | BP | GO:1900369 | negative regulation of post-transcriptional gene silenci | 1/1829 | 13/10880 | 0.908746400534864 | 0.98938732346422 | 0.913930459866037 | FMR1 | 1 | FALSE | FALSE |
| robust_down | BP | GO:1901863 | positive regulation of muscle tissue development | 1/1829 | 13/10880 | 0.908746400534864 | 0.98938732346422 | 0.913930459866037 | NACA | 1 | FALSE | FALSE |
| robust_down | BP | GO:1902946 | protein localization to early endosome | 1/1829 | 13/10880 | 0.908746400534864 | 0.98938732346422 | 0.913930459866037 | EZR | 1 | FALSE | FALSE |
| robust_down | BP | GO:1904380 | endoplasmic reticulum mannose trimming | 1/1829 | 13/10880 | 0.908746400534864 | 0.98938732346422 | 0.913930459866037 | EDEM2 | 1 | FALSE | FALSE |
| robust_down | BP | GO:1905668 | positive regulation of protein localization to endosome | 1/1829 | 13/10880 | 0.908746400534864 | 0.98938732346422 | 0.913930459866037 | EZR | 1 | FALSE | FALSE |
| robust_down | BP | GO:2001258 | negative regulation of cation channel activity | 1/1829 | 13/10880 | 0.908746400534864 | 0.98938732346422 | 0.913930459866037 | FMR1 | 1 | FALSE | FALSE |
| robust_down | BP | GO:0009408 | response to heat | 10/1829 | 83/10880 | 0.910109847124014 | 0.989941470012424 | 0.91444234373358 | SCARA5/CREBBP/EP300/EIF2B5/SIRT1/DAXX/CLPB/IRA | 10 | FALSE | FALSE |
| robust_down | BP | GO:0014855 | striated muscle cell proliferation | 6/1829 | 54/10880 | 0.910379604212288 | 0.989941470012424 | 0.91444234373358 | SKI/TGFBR3/FOS/TGFBR1/PIM1/RBPJ | 6 | FALSE | FALSE |
| robust_down | BP | GO:0141084 | inflammasome-mediated signaling pathway | 6/1829 | 54/10880 | 0.910379604212288 | 0.989941470012424 | 0.91444234373358 | PEPD/TLR4/KCNJ8/PRKD1/MAVS/CD36 | 6 | FALSE | FALSE |
| robust_down | BP | GO:0019068 | virion assembly | 3/1829 | 31/10880 | 0.912956247186492 | 0.989941470012424 | 0.91444234373358 | VPS37C/TBC1D20/CHMP3 | 3 | FALSE | FALSE |
| robust_down | BP | GO:0033146 | regulation of intracellular estrogen receptor signaling p | 3/1829 | 31/10880 | 0.912956247186492 | 0.989941470012424 | 0.91444234373358 | KMT2D/UBA5/KANK2 | 3 | FALSE | FALSE |
| robust_down | BP | GO:0046473 | phosphatidic acid metabolic process | 3/1829 | 31/10880 | 0.912956247186492 | 0.989941470012424 | 0.91444234373358 | GPAT4/PLA2G2A/LPIN1 | 3 | FALSE | FALSE |
| robust_down | BP | GO:0099054 | presynapse assembly | 3/1829 | 31/10880 | 0.912956247186492 | 0.989941470012424 | 0.91444234373358 | NLGN2/DVL1/CBLN1 | 3 | FALSE | FALSE |
| robust_down | BP | GO:0021695 | cerebellar cortex development | 4/1829 | 39/10880 | 0.912960625214848 | 0.989941470012424 | 0.91444234373358 | NAGLU/OGDH/RORA/CBLN1 | 4 | FALSE | FALSE |
| robust_down | BP | GO:0060071 | Wnt signaling pathway, planar cell polarity pathway | 4/1829 | 39/10880 | 0.912960625214848 | 0.989941470012424 | 0.91444234373358 | DVL1/RAC1/ZNRF3/RHOA | 4 | FALSE | FALSE |
| robust_down | BP | GO:0141085 | regulation of inflammasome-mediated signaling pathwa | 4/1829 | 39/10880 | 0.912960625214848 | 0.989941470012424 | 0.91444234373358 | TLR4/PRKD1/MAVS/CD36 | 4 | FALSE | FALSE |
| robust_down | BP | GO:0099111 | microtubule-based transport | 22/1829 | 166/10880 | 0.913212922486784 | 0.989941470012424 | 0.91444234373358 | ARHGAP21/WDR19/SSNA1/TMEM201/SYBU/AP3S2/IFT1 | 22 | FALSE | FALSE |
| robust_down | BP | GO:0006140 | regulation of nucleotide metabolic process | 7/1829 | 62/10880 | 0.915367288497065 | 0.989941470012424 | 0.91444234373358 | PID1/NUPR1/EP300/ENO1/PSEN1/JMJD8/GIT1 | 7 | FALSE | FALSE |
| robust_down | BP | GO:0032786 | positive regulation of DNA-templated transcription, elon | 7/1829 | 62/10880 | 0.915367288497065 | 0.989941470012424 | 0.91444234373358 | CDK13/MED8/PWWP2B/TOX4/ELL/BRD4/SUPT6H | 7 | FALSE | FALSE |
| robust_down | BP | GO:1900542 | regulation of purine nucleotide metabolic process | 7/1829 | 62/10880 | 0.915367288497065 | 0.989941470012424 | 0.91444234373358 | PID1/NUPR1/EP300/ENO1/PSEN1/JMJD8/GIT1 | 7 | FALSE | FALSE |
| robust_down | BP | GO:1903432 | regulation of TORC1 signaling | 12/1829 | 98/10880 | 0.916199945828978 | 0.989941470012424 | 0.91444234373358 | EP300/SZT2/DEPTOR/NPC1/RHEB/CASTOR2/YWHAZ/US | 12 | FALSE | FALSE |
| robust_down | BP | GO:0009134 | nucleoside diphosphate catabolic process | 11/1829 | 91/10880 | 0.916547989777639 | 0.989941470012424 | 0.91444234373358 | NUPR1/EP300/ENO1/FOXK2/PSEN1/FOXK1/NUDT5/GAL | 11 | FALSE | FALSE |
| robust_down | BP | GO:0009191 | ribonucleoside diphosphate catabolic process | 11/1829 | 91/10880 | 0.916547989777639 | 0.989941470012424 | 0.91444234373358 | NUPR1/EP300/ENO1/FOXK2/PSEN1/FOXK1/NUDT5/GAL | 11 | FALSE | FALSE |
| robust_down | BP | GO:0001504 | neurotransmitter uptake | 2/1829 | 23/10880 | 0.918292902947546 | 0.989941470012424 | 0.91444234373358 | SLC22A3/CLN8 | 2 | FALSE | FALSE |
| robust_down | BP | GO:0006656 | phosphatidylcholine biosynthetic process | 2/1829 | 23/10880 | 0.918292902947546 | 0.989941470012424 | 0.91444234373358 | GPAT4/LPCAT3 | 2 | FALSE | FALSE |
| robust_down | BP | GO:0033198 | response to ATP | 2/1829 | 23/10880 | 0.918292902947546 | 0.989941470012424 | 0.91444234373358 | KCNJ11/KCNJ8 | 2 | FALSE | FALSE |
| robust_down | BP | GO:0035456 | response to interferon-beta | 2/1829 | 23/10880 | 0.918292902947546 | 0.989941470012424 | 0.91444234373358 | GPR146/IFITM2 | 2 | FALSE | FALSE |
| robust_down | BP | GO:0043039 | tRNA aminoacylation | 2/1829 | 23/10880 | 0.918292902947546 | 0.989941470012424 | 0.91444234373358 | GATC/FARSA | 2 | FALSE | FALSE |
| robust_down | BP | GO:0043268 | positive regulation of potassium ion transport | 2/1829 | 23/10880 | 0.918292902947546 | 0.989941470012424 | 0.91444234373358 | KCNIP2/FLNA | 2 | FALSE | FALSE |
| robust_down | BP | GO:0060333 | type II interferon-mediated signaling pathway | 2/1829 | 23/10880 | 0.918292902947546 | 0.989941470012424 | 0.91444234373358 | RAF1/PPARG | 2 | FALSE | FALSE |
| robust_down | BP | GO:0099623 | regulation of cardiac muscle cell membrane repolarizati | 2/1829 | 23/10880 | 0.918292902947546 | 0.989941470012424 | 0.91444234373358 | AKAP9/FLNA | 2 | FALSE | FALSE |
| robust_down | BP | GO:1905332 | positive regulation of morphogenesis of an epithelium | 2/1829 | 23/10880 | 0.918292902947546 | 0.989941470012424 | 0.91444234373358 | LGR4/MMRN2 | 2 | FALSE | FALSE |
| robust_down | BP | GO:0007127 | meiosis I | 6/1829 | 55/10880 | 0.919012127905399 | 0.989941470012424 | 0.91444234373358 | FOXJ2/BAG6/SLC2A8/RAD50/UBR2/TDRD9 | 6 | FALSE | FALSE |
| robust_down | BP | GO:1901657 | glycosyl compound metabolic process | 6/1829 | 55/10880 | 0.919012127905399 | 0.989941470012424 | 0.91444234373358 | DPYD/AKR1C1/ADA/GLA/NAGA/AKR1C3 | 6 | FALSE | FALSE |
| robust_down | BP | GO:0002437 | inflammatory response to antigenic stimulus | 4/1829 | 40/10880 | 0.922624523098168 | 0.989941470012424 | 0.91444234373358 | C3/FURIN/YES1/RBPJ | 4 | FALSE | FALSE |
| robust_down | BP | GO:0006111 | regulation of gluconeogenesis | 4/1829 | 40/10880 | 0.922624523098168 | 0.989941470012424 | 0.91444234373358 | EP300/FOXO1/SIRT1/PPP4R3B | 4 | FALSE | FALSE |
| robust_down | BP | GO:0034314 | Arp2/3 complex-mediated actin nucleation | 4/1829 | 40/10880 | 0.922624523098168 | 0.989941470012424 | 0.91444234373358 | WASF2/CYFIP1/ARFIP2/ARPC4 | 4 | FALSE | FALSE |
| robust_down | BP | GO:0006281 | DNA repair | 73/1829 | 500/10880 | 0.92335682066519 | 0.989941470012424 | 0.91444234373358 | EGFR/KDM1A/WRN/CREBBP/RBBP8/POLE/RAD1/ALKBH | 73 | FALSE | FALSE |
| robust_down | BP | GO:0045943 | positive regulation of transcription by RNA polymerase I | 3/1829 | 32/10880 | 0.923567664346026 | 0.989941470012424 | 0.91444234373358 | ATF4/SF3B1/BAZ1B | 3 | FALSE | FALSE |
| robust_down | BP | GO:0046850 | regulation of bone remodeling | 3/1829 | 32/10880 | 0.923567664346026 | 0.989941470012424 | 0.91444234373358 | SYT7/SLC4A2/CD38 | 3 | FALSE | FALSE |
| robust_down | BP | GO:0070232 | regulation of T cell apoptotic process | 3/1829 | 32/10880 | 0.923567664346026 | 0.989941470012424 | 0.91444234373358 | ADA/BCL3/TSC22D3 | 3 | FALSE | FALSE |
| robust_down | BP | GO:0072344 | rescue of stalled ribosome | 3/1829 | 32/10880 | 0.923567664346026 | 0.989941470012424 | 0.91444234373358 | RACK1/PELO/EIF4E2 | 3 | FALSE | FALSE |
| robust_down | BP | GO:0022412 | cellular process involved in reproduction in multicellula | 29/1829 | 215/10880 | 0.923644732040797 | 0.989941470012424 | 0.91444234373358 | TTLL5/PTCH1/MTA2/RARA/MARF1/SERPINA5/PAQR5/Y | 29 | FALSE | FALSE |
| robust_down | BP | GO:0019364 | pyridine nucleotide catabolic process | 10/1829 | 85/10880 | 0.923988395406474 | 0.989941470012424 | 0.91444234373358 | NUPR1/EP300/ENO1/FOXK2/PSEN1/FOXK1/GALK1/OGD | 10 | FALSE | FALSE |
| robust_down | BP | GO:0046032 | ADP catabolic process | 10/1829 | 85/10880 | 0.923988395406474 | 0.989941470012424 | 0.91444234373358 | NUPR1/EP300/ENO1/FOXK2/PSEN1/FOXK1/GALK1/OGD | 10 | FALSE | FALSE |
| robust_down | BP | GO:0000212 | meiotic spindle organization | 1/1829 | 14/10880 | 0.9241050858594 | 0.989941470012424 | 0.91444234373358 | TUBG1 | 1 | FALSE | FALSE |
| robust_down | BP | GO:0006285 | base-excision repair, AP site formation | 1/1829 | 14/10880 | 0.9241050858594 | 0.989941470012424 | 0.91444234373358 | MBD4 | 1 | FALSE | FALSE |

| set | ONTOLOGY | ID | Description | GeneRatio | BgRatio | pvalue | p.adjust | qvalue | geneID | Count | contains_NPPA | contains_NPPB |
|---|---|---|---|---|---|---|---|---|---|---|---|---|
| robust_down | BP | GO:0009068 | aspartate family amino acid catabolic process | 1/1829 | 14/10880 | 0.9241050858594 | 0.989941470012424 | 0.91444234373358 | GOT1 | 1 | FALSE | FALSE |
| robust_down | BP | GO:0009148 | pyrimidine nucleoside triphosphate biosynthetic process | 1/1829 | 14/10880 | 0.9241050858594 | 0.989941470012424 | 0.91444234373358 | UCK1 | 1 | FALSE | FALSE |
| robust_down | BP | GO:0010042 | response to manganese ion | 1/1829 | 14/10880 | 0.9241050858594 | 0.989941470012424 | 0.91444234373358 | ATF4 | 1 | FALSE | FALSE |
| robust_down | BP | GO:0016024 | CDP-diacylglycerol biosynthetic process | 1/1829 | 14/10880 | 0.9241050858594 | 0.989941470012424 | 0.91444234373358 | GPAT4 | 1 | FALSE | FALSE |
| robust_down | BP | GO:0016558 | protein import into peroxisome matrix | 1/1829 | 14/10880 | 0.9241050858594 | 0.989941470012424 | 0.91444234373358 | LONP2 | 1 | FALSE | FALSE |
| robust_down | BP | GO:0019885 | antigen processing and presentation of endogenous pep | 1/1829 | 14/10880 | 0.9241050858594 | 0.989941470012424 | 0.91444234373358 | AZGP1 | 1 | FALSE | FALSE |
| robust_down | BP | GO:0021602 | cranial nerve morphogenesis | 1/1829 | 14/10880 | 0.9241050858594 | 0.989941470012424 | 0.91444234373358 | MAFB | 1 | FALSE | FALSE |
| robust_down | BP | GO:0030033 | microvillus assembly | 1/1829 | 14/10880 | 0.9241050858594 | 0.989941470012424 | 0.91444234373358 | EZR | 1 | FALSE | FALSE |
| robust_down | BP | GO:0030167 | proteoglycan catabolic process | 1/1829 | 14/10880 | 0.9241050858594 | 0.989941470012424 | 0.91444234373358 | NAGLU | 1 | FALSE | FALSE |
| robust_down | BP | GO:0031281 | positive regulation of cyclase activity | 1/1829 | 14/10880 | 0.9241050858594 | 0.989941470012424 | 0.91444234373358 | CAP1 | 1 | FALSE | FALSE |
| robust_down | BP | GO:0032530 | regulation of microvillus organization | 1/1829 | 14/10880 | 0.9241050858594 | 0.989941470012424 | 0.91444234373358 | EZR | 1 | FALSE | FALSE |
| robust_down | BP | GO:0033238 | regulation of amine metabolic process | 1/1829 | 14/10880 | 0.9241050858594 | 0.989941470012424 | 0.91444234373358 | NR4A2 | 1 | FALSE | FALSE |
| robust_down | BP | GO:0035338 | long-chain fatty-acyl-CoA biosynthetic process | 1/1829 | 14/10880 | 0.9241050858594 | 0.989941470012424 | 0.91444234373358 | ACSL1 | 1 | FALSE | FALSE |
| robust_down | BP | GO:0035720 | intraciliary anterograde transport | 1/1829 | 14/10880 | 0.9241050858594 | 0.989941470012424 | 0.91444234373358 | IFT122 | 1 | FALSE | FALSE |
| robust_down | BP | GO:0035864 | response to potassium ion | 1/1829 | 14/10880 | 0.9241050858594 | 0.989941470012424 | 0.91444234373358 | CACNA1H | 1 | FALSE | FALSE |
| robust_down | BP | GO:0042430 | indole-containing compound metabolic process | 1/1829 | 14/10880 | 0.9241050858594 | 0.989941470012424 | 0.91444234373358 | PDE1B | 1 | FALSE | FALSE |
| robust_down | BP | GO:0043248 | proteasome assembly | 1/1829 | 14/10880 | 0.9241050858594 | 0.989941470012424 | 0.91444234373358 | ADRM1 | 1 | FALSE | FALSE |
| robust_down | BP | GO:0044743 | protein transmembrane import into intracellular organe | 1/1829 | 14/10880 | 0.9241050858594 | 0.989941470012424 | 0.91444234373358 | LONP2 | 1 | FALSE | FALSE |
| robust_down | BP | GO:0045061 | thymic T cell selection | 1/1829 | 14/10880 | 0.9241050858594 | 0.989941470012424 | 0.91444234373358 | NFATC3 | 1 | FALSE | FALSE |
| robust_down | BP | GO:0045932 | negative regulation of muscle contraction | 1/1829 | 14/10880 | 0.9241050858594 | 0.989941470012424 | 0.91444234373358 | ZC3H12A | 1 | FALSE | FALSE |
| robust_down | BP | GO:0046040 | IMP metabolic process | 1/1829 | 14/10880 | 0.9241050858594 | 0.989941470012424 | 0.91444234373358 | ATIC | 1 | FALSE | FALSE |
| robust_down | BP | GO:0048641 | regulation of skeletal muscle tissue development | 1/1829 | 14/10880 | 0.9241050858594 | 0.989941470012424 | 0.91444234373358 | NACA | 1 | FALSE | FALSE |
| robust_down | BP | GO:0050974 | detection of mechanical stimulus involved in sensory pe | 1/1829 | 14/10880 | 0.9241050858594 | 0.989941470012424 | 0.91444234373358 | TMEM87A | 1 | FALSE | FALSE |
| robust_down | BP | GO:0051299 | centrosome separation | 1/1829 | 14/10880 | 0.9241050858594 | 0.989941470012424 | 0.91444234373358 | NDEL1 | 1 | FALSE | FALSE |
| robust_down | BP | GO:0051953 | negative regulation of amine transport | 1/1829 | 14/10880 | 0.9241050858594 | 0.989941470012424 | 0.91444234373358 | ADRA2B | 1 | FALSE | FALSE |
| robust_down | BP | GO:0051957 | positive regulation of amino acid transport | 1/1829 | 14/10880 | 0.9241050858594 | 0.989941470012424 | 0.91444234373358 | PSEN1 | 1 | FALSE | FALSE |
| robust_down | BP | GO:0060143 | positive regulation of syncytium formation by plasma m | 1/1829 | 14/10880 | 0.9241050858594 | 0.989941470012424 | 0.91444234373358 | EHD2 | 1 | FALSE | FALSE |
| robust_down | BP | GO:0061734 | type 2 mitophagy | 1/1829 | 14/10880 | 0.9241050858594 | 0.989941470012424 | 0.91444234373358 | OPTN | 1 | FALSE | FALSE |
| robust_down | BP | GO:0099116 | tRNA 5'-end processing | 1/1829 | 14/10880 | 0.9241050858594 | 0.989941470012424 | 0.91444234373358 | RPP25 | 1 | FALSE | FALSE |
| robust_down | BP | GO:0170043 | non-proteinogenic amino acid biosynthetic process | 1/1829 | 14/10880 | 0.9241050858594 | 0.989941470012424 | 0.91444234373358 | DPYD | 1 | FALSE | FALSE |
| robust_down | BP | GO:1902916 | positive regulation of protein polyubiquitination | 1/1829 | 14/10880 | 0.9241050858594 | 0.989941470012424 | 0.91444234373358 | BIRC2 | 1 | FALSE | FALSE |
| robust_down | BP | GO:1904507 | positive regulation of telomere maintenance in respon | 1/1829 | 14/10880 | 0.9241050858594 | 0.989941470012424 | 0.91444234373358 | INO80 | 1 | FALSE | FALSE |
| robust_down | BP | GO:1905666 | regulation of protein localization to endosome | 1/1829 | 14/10880 | 0.9241050858594 | 0.989941470012424 | 0.91444234373358 | EZR | 1 | FALSE | FALSE |
| robust_down | BP | GO:0045010 | actin nucleation | 5/1829 | 48/10880 | 0.924145937354364 | 0.989941470012424 | 0.91444234373358 | GSN/WASF2/CYFIP1/ARFIP2/ARPC4 | 5 | FALSE | FALSE |
| robust_down | BP | GO:1904356 | regulation of telomere maintenance via telomere length | 5/1829 | 48/10880 | 0.924145937354364 | 0.989941470012424 | 0.91444234373358 | HNRNPA2B1/TCP1/HNRNPU/CCT7/TNKS2 | 5 | FALSE | FALSE |
| robust_down | BP | GO:0016052 | carbohydrate catabolic process | 18/1829 | 141/10880 | 0.924303891128982 | 0.989941470012424 | 0.91444234373358 | NUPR1/EP300/ENO1/FUT1/NAGA/MAN2B1/FOXK2/PYG | 18 | FALSE | FALSE |
| robust_down | BP | GO:0006611 | protein export from nucleus | 6/1829 | 56/10880 | 0.926908753874352 | 0.989941470012424 | 0.91444234373358 | NUP214/YWHAE/PRKD1/HSPA9/PKD1/RANGAP1 | 6 | FALSE | FALSE |
| robust_down | BP | GO:0098930 | axonal transport | 6/1829 | 56/10880 | 0.926908753874352 | 0.989941470012424 | 0.91444234373358 | SYBU/AP3S2/ARL8A/KIF5C/NDEL1/DYNC1H1 | 6 | FALSE | FALSE |
| robust_down | BP | GO:0008088 | axo-dendritic transport | 8/1829 | 71/10880 | 0.927457970841979 | 0.989941470012424 | 0.91444234373358 | SYBU/AP3S2/FLOT2/HNRNPU/ARL8A/KIF5C/NDEL1/DYN | 8 | FALSE | FALSE |
| robust_down | BP | GO:0072655 | establishment of protein localization to mitochondrion | 14/1829 | 114/10880 | 0.927936033143908 | 0.989941470012424 | 0.91444234373358 | SREBF1/MTCH1/TOMM40/MFF/RHOU/BNIP3L/CHCHD4/ | 14 | FALSE | FALSE |
| robust_down | BP | GO:0031109 | microtubule polymerization or depolymerization | 15/1829 | 121/10880 | 0.928032241742348 | 0.989941470012424 | 0.91444234373358 | SSNA1/TPPP/CDK5RAP2/AKAP9/RAC1/MECP2/NEDD1/P | 15 | FALSE | FALSE |
| robust_down | BP | GO:0039531 | regulation of cytoplasmic pattern recognition receptor s | 13/1829 | 107/10880 | 0.92805402751895 | 0.989941470012424 | 0.91444234373358 | PTPRS/BIRC2/GPATCH3/UFD1/BIRC3/RNF125/SMPDL3A | 13 | FALSE | FALSE |
| robust_down | BP | GO:0031570 | DNA integrity checkpoint signaling | 12/1829 | 100/10880 | 0.928432197435591 | 0.989941470012424 | 0.91444234373358 | RAD1/FOXO4/FOXN3/DOT1L/CDK2/RINT1/MBTPS1/RFW | 12 | FALSE | FALSE |
| robust_down | BP | GO:0008637 | apoptotic mitochondrial changes | 11/1829 | 93/10880 | 0.929127667635785 | 0.989941470012424 | 0.91444234373358 | AIFM2/SLC25A4/SMAD3/BNIP3L/TIMM50/GSK3A/RHOT | 11 | FALSE | FALSE |
| robust_down | BP | GO:0065004 | protein-DNA complex assembly | 18/1829 | 142/10880 | 0.929265497625358 | 0.989941470012424 | 0.91444234373358 | BRD2/TAF11/MED8/NPM1/NFKBIZ/THRA/RRN3/CHRAC1 | 18 | FALSE | FALSE |
| robust_down | BP | GO:0000272 | polysaccharide catabolic process | 2/1829 | 24/10880 | 0.92961901288378 | 0.989941470012424 | 0.91444234373358 | PYGL/ATG2B | 2 | FALSE | FALSE |
| robust_down | BP | GO:0003298 | physiological muscle hypertrophy | 2/1829 | 24/10880 | 0.92961901288378 | 0.989941470012424 | 0.91444234373358 | GSK3A/G6PD | 2 | FALSE | FALSE |
| robust_down | BP | GO:0003301 | physiological cardiac muscle hypertrophy | 2/1829 | 24/10880 | 0.92961901288378 | 0.989941470012424 | 0.91444234373358 | GSK3A/G6PD | 2 | FALSE | FALSE |
| robust_down | BP | GO:0005980 | glycogen catabolic process | 2/1829 | 24/10880 | 0.92961901288378 | 0.989941470012424 | 0.91444234373358 | PYGL/ATG2B | 2 | FALSE | FALSE |
| robust_down | BP | GO:0007131 | reciprocal meiotic recombination | 2/1829 | 24/10880 | 0.92961901288378 | 0.989941470012424 | 0.91444234373358 | RAD50/UBR2 | 2 | FALSE | FALSE |
| robust_down | BP | GO:0007218 | neuropeptide signaling pathway | 2/1829 | 24/10880 | 0.92961901288378 | 0.989941470012424 | 0.91444234373358 | RELA/GNAQ | 2 | FALSE | FALSE |
| robust_down | BP | GO:0009251 | glucan catabolic process | 2/1829 | 24/10880 | 0.92961901288378 | 0.989941470012424 | 0.91444234373358 | PYGL/ATG2B | 2 | FALSE | FALSE |
| robust_down | BP | GO:0016202 | regulation of striated muscle tissue development | 2/1829 | 24/10880 | 0.92961901288378 | 0.989941470012424 | 0.91444234373358 | NACA/SMAD3 | 2 | FALSE | FALSE |
| robust_down | BP | GO:0021696 | cerebellar cortex morphogenesis | 2/1829 | 24/10880 | 0.92961901288378 | 0.989941470012424 | 0.91444234373358 | RORA/CBLN1 | 2 | FALSE | FALSE |
| robust_down | BP | GO:0032147 | activation of protein kinase activity | 2/1829 | 24/10880 | 0.92961901288378 | 0.989941470012424 | 0.91444234373358 | FBN1/PPIA | 2 | FALSE | FALSE |
| robust_down | BP | GO:0032785 | negative regulation of DNA-templated transcription, elo | 2/1829 | 24/10880 | 0.92961901288378 | 0.989941470012424 | 0.91444234373358 | HNRNPU/HEXIM1 | 2 | FALSE | FALSE |
| robust_down | BP | GO:0035751 | regulation of lysosomal lumen pH | 2/1829 | 24/10880 | 0.92961901288378 | 0.989941470012424 | 0.91444234373358 | ATP6V0A1/ATP6AP2 | 2 | FALSE | FALSE |
| robust_down | BP | GO:0040036 | regulation of fibroblast growth factor receptor signalin | 2/1829 | 24/10880 | 0.92961901288378 | 0.989941470012424 | 0.91444234373358 | SPRY2/FAM20C | 2 | FALSE | FALSE |
| robust_down | BP | GO:0043038 | amino acid activation | 2/1829 | 24/10880 | 0.92961901288378 | 0.989941470012424 | 0.91444234373358 | GATC/FARSA | 2 | FALSE | FALSE |
| robust_down | BP | GO:0045880 | positive regulation of smoothened signaling pathway | 2/1829 | 24/10880 | 0.92961901288378 | 0.989941470012424 | 0.91444234373358 | DLG5/PDCL | 2 | FALSE | FALSE |
| robust_down | BP | GO:0061049 | cell growth involved in cardiac muscle cell development | 2/1829 | 24/10880 | 0.92961901288378 | 0.989941470012424 | 0.91444234373358 | GSK3A/G6PD | 2 | FALSE | FALSE |
| robust_down | BP | GO:0086064 | cell communication by electrical coupling involved in ca | 2/1829 | 24/10880 | 0.92961901288378 | 0.989941470012424 | 0.91444234373358 | ATP1A1/RYR2 | 2 | FALSE | FALSE |

| set | ONTOLOGY | ID | Description | GeneRatio | BgRatio | pvalue | p.adjust | qvalue | geneID | Count | contains_NPPA | contains_NPPB |
|---|---|---|---|---|---|---|---|---|---|---|---|---|
| robust_down | BP | GO:0140527 | reciprocal homologous recombination | 2/1829 | 24/10880 | 0.92961901288378 | 0.989941470012424 | 0.91444234373358 | RAD50/UBR2 | 2 | FALSE | FALSE |
| robust_down | BP | GO:0140896 | cGAS/STING signaling pathway | 2/1829 | 24/10880 | 0.92961901288378 | 0.989941470012424 | 0.91444234373358 | SMPDL3A/ZDHHC9 | 2 | FALSE | FALSE |
| robust_down | BP | GO:2000279 | negative regulation of DNA biosynthetic process | 2/1829 | 24/10880 | 0.92961901288378 | 0.989941470012424 | 0.91444234373358 | DUSP1/HNRNPU | 2 | FALSE | FALSE |
| robust_down | BP | GO:0060337 | type I interferon-mediated signaling pathway | 7/1829 | 64/10880 | 0.930286436788379 | 0.990242926827208 | 0.91472080956676 | MORC3/IFITM2/IRAK1/SAMHD1/TANK/EIF4E2/MAVS | 7 | FALSE | FALSE |
| robust_down | BP | GO:0060761 | negative regulation of response to cytokine stimulus | 7/1829 | 64/10880 | 0.930286436788379 | 0.990242926827208 | 0.91472080956676 | KLF4/USP25/PPARG/OTUD4/SAMHD1/TANK/EIF4E2 | 7 | FALSE | FALSE |
| robust_down | BP | GO:0099172 | presynapse organization | 4/1829 | 41/10880 | 0.93131306796883 | 0.990765238265111 | 0.915203286268568 | NLGN2/DVL1/TLN2/CBLN1 | 4 | FALSE | FALSE |
| robust_down | BP | GO:0032205 | negative regulation of telomere maintenance | 3/1829 | 33/10880 | 0.932981253885191 | 0.990765238265111 | 0.915203286268568 | HNRNPU/RAD50/TNKS2 | 3 | FALSE | FALSE |
| robust_down | BP | GO:0043393 | regulation of protein binding | 3/1829 | 33/10880 | 0.932981253885191 | 0.990765238265111 | 0.915203286268568 | RACK1/ADAM15/AKTIP | 3 | FALSE | FALSE |
| robust_down | BP | GO:0046825 | regulation of protein export from nucleus | 3/1829 | 33/10880 | 0.932981253885191 | 0.990765238265111 | 0.915203286268568 | YWHAE/PRKD1/RANGAP1 | 3 | FALSE | FALSE |
| robust_down | BP | GO:2000179 | positive regulation of neural precursor cell proliferation | 3/1829 | 33/10880 | 0.932981253885191 | 0.990765238265111 | 0.915203286268568 | KDM1A/FLNA/ADGRG1 | 3 | FALSE | FALSE |
| robust_down | BP | GO:2001257 | regulation of cation channel activity | 3/1829 | 33/10880 | 0.932981253885191 | 0.990765238265111 | 0.915203286268568 | AHNAK/FMR1/HTT | 3 | FALSE | FALSE |
| robust_down | BP | GO:0035265 | organ growth | 16/1829 | 129/10880 | 0.933265636941591 | 0.990765238265111 | 0.915203286268568 | SPRY2/FBLN5/SKI/ACACB/TGFBR3/RARA/TSKU/TGFBR2 | 16 | FALSE | FALSE |
| robust_down | BP | GO:0002832 | negative regulation of response to biotic stimulus | 13/1829 | 108/10880 | 0.93343814805144 | 0.990765238265111 | 0.915203286268568 | SERPING1/MCOLN1/YWHAZ/RNF26/DDX39A/PPARG/AR | 13 | FALSE | FALSE |
| robust_down | BP | GO:0006513 | protein monoubiquitination | 6/1829 | 57/10880 | 0.934119204324707 | 0.990765238265111 | 0.915203286268568 | BIRC2/TOPORS/UBE2E3/RNF220/ITCH/UBE2O | 6 | FALSE | FALSE |
| robust_down | BP | GO:0097479 | synaptic vesicle localization | 6/1829 | 57/10880 | 0.934119204324707 | 0.990765238265111 | 0.915203286268568 | NLGN2/SYN2/SYN1/AP3S2/KIF5C/HTT | 6 | FALSE | FALSE |
| robust_down | BP | GO:0072526 | pyridine-containing compound catabolic process | 10/1829 | 87/10880 | 0.935991812387871 | 0.990765238265111 | 0.915203286268568 | NUPR1/EP300/ENO1/FOXK2/PSEN1/FOXK1/GALK1/OGD | 10 | FALSE | FALSE |
| robust_down | BP | GO:0055017 | cardiac muscle tissue growth | 7/1829 | 65/10880 | 0.936842542561027 | 0.990765238265111 | 0.915203286268568 | SKI/TGFBR3/GSK3A/G6PD/TGFBR1/PIM1/RBPJ | 7 | FALSE | FALSE |
| robust_down | BP | GO:0071357 | cellular response to type I interferon | 7/1829 | 65/10880 | 0.936842542561027 | 0.990765238265111 | 0.915203286268568 | MORC3/IFITM2/IRAK1/SAMHD1/TANK/EIF4E2/MAVS | 7 | FALSE | FALSE |
| robust_down | BP | GO:0001991 | regulation of systemic arterial blood pressure by circula | 1/1829 | 15/10880 | 0.936879961431198 | 0.990765238265111 | 0.915203286268568 | ATP6AP2 | 1 | FALSE | FALSE |
| robust_down | BP | GO:0006086 | pyruvate decarboxylation to acetyl-CoA | 1/1829 | 15/10880 | 0.936879961431198 | 0.990765238265111 | 0.915203286268568 | TPK1 | 1 | FALSE | FALSE |
| robust_down | BP | GO:0007260 | tyrosine phosphorylation of STAT protein | 1/1829 | 15/10880 | 0.936879961431198 | 0.990765238265111 | 0.915203286268568 | HES1 | 1 | FALSE | FALSE |
| robust_down | BP | GO:0007608 | sensory perception of smell | 1/1829 | 15/10880 | 0.936879961431198 | 0.990765238265111 | 0.915203286268568 | PDE4A | 1 | FALSE | FALSE |
| robust_down | BP | GO:0032874 | positive regulation of stress-activated MAPK cascade | 1/1829 | 15/10880 | 0.936879961431198 | 0.990765238265111 | 0.915203286268568 | TLR4 | 1 | FALSE | FALSE |
| robust_down | BP | GO:0032967 | positive regulation of collagen biosynthetic process | 1/1829 | 15/10880 | 0.936879961431198 | 0.990765238265111 | 0.915203286268568 | RGCC | 1 | FALSE | FALSE |
| robust_down | BP | GO:0035089 | establishment of apical/basal cell polarity | 1/1829 | 15/10880 | 0.936879961431198 | 0.990765238265111 | 0.915203286268568 | RHOA | 1 | FALSE | FALSE |
| robust_down | BP | GO:0044790 | suppression of viral release by host | 1/1829 | 15/10880 | 0.936879961431198 | 0.990765238265111 | 0.915203286268568 | CHMP3 | 1 | FALSE | FALSE |
| robust_down | BP | GO:0045723 | positive regulation of fatty acid biosynthetic process | 1/1829 | 15/10880 | 0.936879961431198 | 0.990765238265111 | 0.915203286268568 | GPIHBP1 | 1 | FALSE | FALSE |
| robust_down | BP | GO:0046341 | CDP-diacylglycerol metabolic process | 1/1829 | 15/10880 | 0.936879961431198 | 0.990765238265111 | 0.915203286268568 | GPAT4 | 1 | FALSE | FALSE |
| robust_down | BP | GO:0060219 | camera-type eye photoreceptor cell differentiation | 1/1829 | 15/10880 | 0.936879961431198 | 0.990765238265111 | 0.915203286268568 | NAGLU | 1 | FALSE | FALSE |
| robust_down | BP | GO:0060445 | branching involved in salivary gland morphogenesis | 1/1829 | 15/10880 | 0.936879961431198 | 0.990765238265111 | 0.915203286268568 | LAMA5 | 1 | FALSE | FALSE |
| robust_down | BP | GO:0070199 | establishment of protein localization to chromosome | 1/1829 | 15/10880 | 0.936879961431198 | 0.990765238265111 | 0.915203286268568 | TCP1 | 1 | FALSE | FALSE |
| robust_down | BP | GO:0070304 | positive regulation of stress-activated protein kinase sig | 1/1829 | 15/10880 | 0.936879961431198 | 0.990765238265111 | 0.915203286268568 | TLR4 | 1 | FALSE | FALSE |
| robust_down | BP | GO:1902430 | negative regulation of amyloid-beta formation | 1/1829 | 15/10880 | 0.936879961431198 | 0.990765238265111 | 0.915203286268568 | SPON1 | 1 | FALSE | FALSE |
| robust_down | BP | GO:2000369 | regulation of clathrin-dependent endocytosis | 1/1829 | 15/10880 | 0.936879961431198 | 0.990765238265111 | 0.915203286268568 | PIK3CB | 1 | FALSE | FALSE |
| robust_down | BP | GO:2001259 | positive regulation of cation channel activity | 1/1829 | 15/10880 | 0.936879961431198 | 0.990765238265111 | 0.915203286268568 | HTT | 1 | FALSE | FALSE |
| robust_down | BP | GO:0008033 | tRNA processing | 15/1829 | 123/10880 | 0.937923826426701 | 0.990765238265111 | 0.915203286268568 | DUS1L/TSEN2/TRMT2B/TRMT44/GON7/TRMT61A/METT | 15 | FALSE | FALSE |
| robust_down | BP | GO:0009166 | nucleotide catabolic process | 17/1829 | 137/10880 | 0.93808943710042 | 0.990765238265111 | 0.915203286268568 | NUPR1/DPYD/EP300/ADA/ENO1/NUDT4/PDE4A/FOXK2/ | 17 | FALSE | FALSE |
| robust_down | BP | GO:0032210 | regulation of telomere maintenance via telomerase | 4/1829 | 42/10880 | 0.939109136459394 | 0.990765238265111 | 0.915203286268568 | TCP1/HNRNPU/CCT7/TNKS2 | 4 | FALSE | FALSE |
| robust_down | BP | GO:0032435 | negative regulation of proteasomal ubiquitin-dependent | 4/1829 | 42/10880 | 0.939109136459394 | 0.990765238265111 | 0.915203286268568 | UBXN1/BAG6/SENP1/TLK2 | 4 | FALSE | FALSE |
| robust_down | BP | GO:0000079 | regulation of cyclin-dependent protein serine/threonine | 2/1829 | 25/10880 | 0.939448571047337 | 0.990765238265111 | 0.915203286268568 | SERTAD1/PIM1 | 2 | FALSE | FALSE |
| robust_down | BP | GO:0000963 | mitochondrial RNA processing | 2/1829 | 25/10880 | 0.939448571047337 | 0.990765238265111 | 0.915203286268568 | MTO1/LRPPRC | 2 | FALSE | FALSE |
| robust_down | BP | GO:0006376 | mRNA splice site recognition | 2/1829 | 25/10880 | 0.939448571047337 | 0.990765238265111 | 0.915203286268568 | PUF60/SETX | 2 | FALSE | FALSE |
| robust_down | BP | GO:0042026 | protein refolding | 2/1829 | 25/10880 | 0.939448571047337 | 0.990765238265111 | 0.915203286268568 | HSPA9/DNAJA1 | 2 | FALSE | FALSE |
| robust_down | BP | GO:0048634 | regulation of muscle organ development | 2/1829 | 25/10880 | 0.939448571047337 | 0.990765238265111 | 0.915203286268568 | NACA/SMAD3 | 2 | FALSE | FALSE |
| robust_down | BP | GO:0050798 | activated T cell proliferation | 2/1829 | 25/10880 | 0.939448571047337 | 0.990765238265111 | 0.915203286268568 | LRRC32/PPP3CA | 2 | FALSE | FALSE |
| robust_down | BP | GO:0086010 | membrane depolarization during action potential | 2/1829 | 25/10880 | 0.939448571047337 | 0.990765238265111 | 0.915203286268568 | SCN3A/HCN2 | 2 | FALSE | FALSE |
| robust_down | BP | GO:0086019 | cell-cell signaling involved in cardiac conduction | 2/1829 | 25/10880 | 0.939448571047337 | 0.990765238265111 | 0.915203286268568 | FLNA/RYR2 | 2 | FALSE | FALSE |
| robust_down | BP | GO:1901861 | regulation of muscle tissue development | 2/1829 | 25/10880 | 0.939448571047337 | 0.990765238265111 | 0.915203286268568 | NACA/SMAD3 | 2 | FALSE | FALSE |
| robust_down | BP | GO:1904357 | negative regulation of telomere maintenance via telome | 2/1829 | 25/10880 | 0.939448571047337 | 0.990765238265111 | 0.915203286268568 | HNRNPU/TNKS2 | 2 | FALSE | FALSE |
| robust_down | BP | GO:0001510 | RNA methylation | 8/1829 | 73/10880 | 0.939903102848043 | 0.990765238265111 | 0.915203286268568 | TRMT2B/TRMT44/TRMT61A/METTL1/MTO1/FBL/FTSJ3/ | 8 | FALSE | FALSE |
| robust_down | BP | GO:1901879 | regulation of protein depolymerization | 8/1829 | 73/10880 | 0.939903102848043 | 0.990765238265111 | 0.915203286268568 | GSN/EPS8/TMOD3/TMOD1/SPTBN1/TRIOBP/ADD1/FLII | 8 | FALSE | FALSE |
| robust_down | BP | GO:0009144 | purine nucleoside triphosphate metabolic process | 27/1829 | 206/10880 | 0.940666368419611 | 0.990765238265111 | 0.915203286268568 | PID1/NUPR1/EP300/ADA/ENO1/MT-ND1/SLC25A13/MT | 27 | FALSE | FALSE |
| robust_down | BP | GO:0009798 | axis specification | 6/1829 | 58/10880 | 0.940691676554488 | 0.990765238265111 | 0.915203286268568 | PTCH1/SKI/IRX4/TBX3/PCSK6/SMAD4 | 6 | FALSE | FALSE |
| robust_down | BP | GO:0006901 | vesicle coating | 3/1829 | 34/10880 | 0.941315235663065 | 0.990765238265111 | 0.915203286268568 | PREB/AP3S2/SEC16A | 3 | FALSE | FALSE |
| robust_down | BP | GO:0010043 | response to zinc ion | 3/1829 | 34/10880 | 0.941315235663065 | 0.990765238265111 | 0.915203286268568 | VCAM1/HVCN1/MT1E | 3 | FALSE | FALSE |
| robust_down | BP | GO:0034331 | cell junction maintenance | 3/1829 | 34/10880 | 0.941315235663065 | 0.990765238265111 | 0.915203286268568 | NLGN2/CBLN1/GIT1 | 3 | FALSE | FALSE |
| robust_down | BP | GO:0050795 | regulation of behavior | 3/1829 | 34/10880 | 0.941315235663065 | 0.990765238265111 | 0.915203286268568 | ADA/NR1D1/EIF2AK4 | 3 | FALSE | FALSE |
| robust_down | BP | GO:0070296 | sarcoplasmic reticulum calcium ion transport | 3/1829 | 34/10880 | 0.941315235663065 | 0.990765238265111 | 0.915203286268568 | ATP2A2/JPH1/RYR2 | 3 | FALSE | FALSE |
| robust_down | BP | GO:0009137 | purine nucleoside diphosphate catabolic process | 10/1829 | 88/10880 | 0.941351951590527 | 0.990765238265111 | 0.915203286268568 | NUPR1/EP300/ENO1/FOXK2/PSEN1/FOXK1/GALK1/OGD | 10 | FALSE | FALSE |
| robust_down | BP | GO:0009181 | purine ribonucleoside diphosphate catabolic process | 10/1829 | 88/10880 | 0.941351951590527 | 0.990765238265111 | 0.915203286268568 | NUPR1/EP300/ENO1/FOXK2/PSEN1/FOXK1/GALK1/OGD | 10 | FALSE | FALSE |
| robust_down | BP | GO:0007005 | mitochondrion organization | 49/1829 | 352/10880 | 0.941776326821371 | 0.991004879094166 | 0.915424650589604 | DCN/PID1/AIFM2/MTCH1/EP300/ATF4/WDR81/EPAS1/ | 49 | FALSE | FALSE |
| robust_down | BP | GO:0007018 | microtubule-based movement | 35/1829 | 260/10880 | 0.942212826907469 | 0.991004879094166 | 0.915424650589604 | ARHGAP21/TTLL5/WDR19/SSNA1/PLTP/APOB/TMEM20 | 35 | FALSE | FALSE |

| set | ONTOLOGY | ID | Description | GeneRatio | BgRatio | pvalue | p.adjust | qvalue | geneID | Count | contains_NPPA | contains_NPPB |
| --- | --- | --- | --- | --- | --- | --- | --- | --- | --- | --- | --- | --- |
| robust_down | BP | GO:0009141 | nucleoside triphosphate metabolic process | 29/1829 | 220/10880 | 0.942507160257213 | 0.991004879094166 | 0.915424650589604 | PID1/NUPR1/EP300/ADA/ENO1/MT-ND1/SLC25A13/MT | 29 | FALSE | FALSE |
| robust_down | BP | GO:0009451 | RNA modification | 18/1829 | 145/10880 | 0.942539527029223 | 0.991004879094166 | 0.915424650589604 | DUS1L/TRMT2B/TRMT44/GON7/TRMT61A/METTL1/KTI[illegible] | 18 | FALSE | FALSE |
| robust_down | BP | GO:0010608 | post-transcriptional regulation of gene expression | 67/1829 | 470/10880 | 0.945025976428657 | 0.991004879094166 | 0.915424650589604 | ZFP36L2/ZNF385A/RACK1/ILF3/CYFIP1/EIF4EBP2/ATF | 67 | FALSE | FALSE |
| robust_down | BP | GO:0070050 | neuron cellular homeostasis | 4/1829 | 43/10880 | 0.946091147859994 | 0.991004879094166 | 0.915424650589604 | ATP6V0A1/ATP2A2/PSEN1/ATP6AP2 | 4 | FALSE | FALSE |
| robust_down | BP | GO:0006903 | vesicle targeting | 6/1829 | 59/10880 | 0.946672591219159 | 0.991004879094166 | 0.915424650589604 | PREB/PSEN1/NAGLU/SEC16A/EXOC3/FAM91A1 | 6 | FALSE | FALSE |
| robust_down | BP | GO:0018958 | phenol-containing compound metabolic process | 6/1829 | 59/10880 | 0.946672591219159 | 0.991004879094166 | 0.915424650589604 | TPO/EPAS1/PDE1B/SLC1A1/NR4A2/PNMT | 6 | FALSE | FALSE |
| robust_down | BP | GO:0051604 | protein maturation | 65/1829 | 458/10880 | 0.947057749167344 | 0.991004879094166 | 0.915424650589604 | GSN/ALG12/GAS1/PTCH1/THBD/C3/CREBBP/CTSH/C1R/ | 65 | FALSE | FALSE |
| robust_down | BP | GO:0002483 | antigen processing and presentation of endogenous pep | 1/1829 | 16/10880 | 0.947505506810153 | 0.991004879094166 | 0.915424650589604 | AZGP1 | 1 | FALSE | FALSE |
| robust_down | BP | GO:0003156 | regulation of animal organ formation | 1/1829 | 16/10880 | 0.947505506810153 | 0.991004879094166 | 0.915424650589604 | BMP2 | 1 | FALSE | FALSE |
| robust_down | BP | GO:0006525 | arginine metabolic process | 1/1829 | 16/10880 | 0.947505506810153 | 0.991004879094166 | 0.915424650589604 | ART4 | 1 | FALSE | FALSE |
| robust_down | BP | GO:0007588 | excretion | 1/1829 | 16/10880 | 0.947505506810153 | 0.991004879094166 | 0.915424650589604 | AGTR1 | 1 | FALSE | FALSE |
| robust_down | BP | GO:0010288 | response to lead ion | 1/1829 | 16/10880 | 0.947505506810153 | 0.991004879094166 | 0.915424650589604 | CAT | 1 | FALSE | FALSE |
| robust_down | BP | GO:0014856 | skeletal muscle cell proliferation | 1/1829 | 16/10880 | 0.947505506810153 | 0.991004879094166 | 0.915424650589604 | FOS | 1 | FALSE | FALSE |
| robust_down | BP | GO:0015872 | dopamine transport | 1/1829 | 16/10880 | 0.947505506810153 | 0.991004879094166 | 0.915424650589604 | SLC22A3 | 1 | FALSE | FALSE |
| robust_down | BP | GO:0019731 | antibacterial humoral response | 1/1829 | 16/10880 | 0.947505506810153 | 0.991004879094166 | 0.915424650589604 | RNASE6 | 1 | FALSE | FALSE |
| robust_down | BP | GO:0021819 | layer formation in cerebral cortex | 1/1829 | 16/10880 | 0.947505506810153 | 0.991004879094166 | 0.915424650589604 | ADGRG1 | 1 | FALSE | FALSE |
| robust_down | BP | GO:0032413 | negative regulation of ion transmembrane transporter a | 1/1829 | 16/10880 | 0.947505506810153 | 0.991004879094166 | 0.915424650589604 | FMR1 | 1 | FALSE | FALSE |
| robust_down | BP | GO:0032891 | negative regulation of organic acid transport | 1/1829 | 16/10880 | 0.947505506810153 | 0.991004879094166 | 0.915424650589604 | IRS2 | 1 | FALSE | FALSE |
| robust_down | BP | GO:0040037 | negative regulation of fibroblast growth factor receptor | 1/1829 | 16/10880 | 0.947505506810153 | 0.991004879094166 | 0.915424650589604 | SPRY2 | 1 | FALSE | FALSE |
| robust_down | BP | GO:0046580 | negative regulation of Ras protein signal transduction | 1/1829 | 16/10880 | 0.947505506810153 | 0.991004879094166 | 0.915424650589604 | SPRY2 | 1 | FALSE | FALSE |
| robust_down | BP | GO:0050765 | negative regulation of phagocytosis | 1/1829 | 16/10880 | 0.947505506810153 | 0.991004879094166 | 0.915424650589604 | RACK1 | 1 | FALSE | FALSE |
| robust_down | BP | GO:0060382 | regulation of DNA strand elongation | 1/1829 | 16/10880 | 0.947505506810153 | 0.991004879094166 | 0.915424650589604 | INO80 | 1 | FALSE | FALSE |
| robust_down | BP | GO:2000269 | regulation of fibroblast apoptotic process | 1/1829 | 16/10880 | 0.947505506810153 | 0.991004879094166 | 0.915424650589604 | NUPR1 | 1 | FALSE | FALSE |
| robust_down | BP | GO:2001014 | regulation of skeletal muscle cell differentiation | 1/1829 | 16/10880 | 0.947505506810153 | 0.991004879094166 | 0.915424650589604 | DDX5 | 1 | FALSE | FALSE |
| robust_down | BP | GO:2001212 | regulation of vasculogenesis | 1/1829 | 16/10880 | 0.947505506810153 | 0.991004879094166 | 0.915424650589604 | EMP2 | 1 | FALSE | FALSE |
| robust_down | BP | GO:0001754 | eye photoreceptor cell differentiation | 2/1829 | 26/10880 | 0.947964352091076 | 0.991004879094166 | 0.915424650589604 | MYO7A/NAGLU | 2 | FALSE | FALSE |
| robust_down | BP | GO:0019076 | viral release from host cell | 2/1829 | 26/10880 | 0.947964352091076 | 0.991004879094166 | 0.915424650589604 | CHMP3/PPIA | 2 | FALSE | FALSE |
| robust_down | BP | GO:0035891 | exit from host cell | 2/1829 | 26/10880 | 0.947964352091076 | 0.991004879094166 | 0.915424650589604 | CHMP3/PPIA | 2 | FALSE | FALSE |
| robust_down | BP | GO:0046189 | phenol-containing compound biosynthetic process | 2/1829 | 26/10880 | 0.947964352091076 | 0.991004879094166 | 0.915424650589604 | NR4A2/PNMT | 2 | FALSE | FALSE |
| robust_down | BP | GO:0050685 | positive regulation of mRNA processing | 2/1829 | 26/10880 | 0.947964352091076 | 0.991004879094166 | 0.915424650589604 | PRDX6/RBMXL1 | 2 | FALSE | FALSE |
| robust_down | BP | GO:0032008 | positive regulation of TOR signaling | 9/1829 | 82/10880 | 0.948118388110662 | 0.991004879094166 | 0.915424650589604 | EP300/RHEB/AKT3/XBP1/USP32/FNIP2/SEH1L/PIM1/NC | 9 | FALSE | FALSE |
| robust_down | BP | GO:0140888 | interferon-mediated signaling pathway | 9/1829 | 82/10880 | 0.948118388110662 | 0.991004879094166 | 0.915424650589604 | MORC3/RAF1/IFITM2/PPARG/IRAK1/SAMHD1/TANK/EIF | 9 | FALSE | FALSE |
| robust_down | BP | GO:0060338 | regulation of type I interferon-mediated signaling pathw | 3/1829 | 35/10880 | 0.948679314389204 | 0.991390084576672 | 0.915780477893452 | SAMHD1/EIF4E2/MAVS | 3 | FALSE | FALSE |
| robust_down | BP | GO:0006937 | regulation of muscle contraction | 15/1829 | 126/10880 | 0.950573058469035 | 0.993167674430441 | 0.917422497630293 | JUP/ADA/ENO1/AKAP9/ZC3H12A/ATP2A2/DSG2/ADRA2 | 15 | FALSE | FALSE |
| robust_down | BP | GO:0048515 | spermatid differentiation | 13/1829 | 112/10880 | 0.951662154147934 | 0.993555722009789 | 0.917780950274907 | TTLL5/PTCH1/YTHDC2/EPC1/KDM3A/TBC1D20/POC1B/[illegible] | 13 | FALSE | FALSE |
| robust_down | BP | GO:0035195 | miRNA-mediated post-transcriptional gene silencing | 6/1829 | 60/10880 | 0.952106401230231 | 0.993555722009789 | 0.917780950274907 | RIPK1/ZFP36/FMR1/DHX9/DCAF12/EIF4E2 | 6 | FALSE | FALSE |
| robust_down | BP | GO:0019730 | antimicrobial humoral response | 4/1829 | 44/10880 | 0.952332822516069 | 0.993555722009789 | 0.917780950274907 | BCL3/CXCL2/RNASE6/CCL2 | 4 | FALSE | FALSE |
| robust_down | BP | GO:0050881 | musculoskeletal movement | 4/1829 | 44/10880 | 0.952332822516069 | 0.993555722009789 | 0.917780950274907 | CLN8/ADGRD1/PRKD1/VPS54 | 4 | FALSE | FALSE |
| robust_down | BP | GO:0006090 | pyruvate metabolic process | 12/1829 | 105/10880 | 0.952536952494222 | 0.993555722009789 | 0.917780950274907 | NUPR1/EP300/ENO1/PCK2/FOXK2/PSEN1/FOXK1/GALK1 | 12 | FALSE | FALSE |
| robust_down | BP | GO:0006520 | amino acid metabolic process | 22/1829 | 176/10880 | 0.954214707880537 | 0.993555722009789 | 0.917780950274907 | PEPD/MCRIP2/DPYD/ATF4/MPST/BCAT1/GLUL/GGT5/M | 22 | FALSE | FALSE |
| robust_down | BP | GO:0009142 | nucleoside triphosphate biosynthetic process | 10/1829 | 91/10880 | 0.955150297399527 | 0.993555722009789 | 0.917780950274907 | PID1/ENO1/MT-ND1/SLC25A13/MT-ND2/AK3/UCK1/AK | 10 | FALSE | FALSE |
| robust_down | BP | GO:0051966 | regulation of synaptic transmission, glutamatergic | 3/1829 | 36/10880 | 0.955174646440245 | 0.993555722009789 | 0.917780950274907 | NLGN2/PSEN1/CCL2 | 3 | FALSE | FALSE |
| robust_down | BP | GO:0016339 | calcium-dependent cell-cell adhesion via plasma membr | 2/1829 | 27/10880 | 0.955330008411428 | 0.993555722009789 | 0.917780950274907 | PCDHGC3/CDH19 | 2 | FALSE | FALSE |
| robust_down | BP | GO:0045124 | regulation of bone resorption | 2/1829 | 27/10880 | 0.955330008411428 | 0.993555722009789 | 0.917780950274907 | SLC4A2/CD38 | 2 | FALSE | FALSE |
| robust_down | BP | GO:0009163 | nucleoside biosynthetic process | 1/1829 | 17/10880 | 0.956343175076374 | 0.993555722009789 | 0.917780950274907 | ADA | 1 | FALSE | FALSE |
| robust_down | BP | GO:0031128 | developmental induction | 1/1829 | 17/10880 | 0.956343175076374 | 0.993555722009789 | 0.917780950274907 | BMP2 | 1 | FALSE | FALSE |
| robust_down | BP | GO:0032781 | positive regulation of ATP-dependent activity | 1/1829 | 17/10880 | 0.956343175076374 | 0.993555722009789 | 0.917780950274907 | HNRNPU | 1 | FALSE | FALSE |
| robust_down | BP | GO:0034404 | nucleobase-containing small molecule biosynthetic proc | 1/1829 | 17/10880 | 0.956343175076374 | 0.993555722009789 | 0.917780950274907 | ADA | 1 | FALSE | FALSE |
| robust_down | BP | GO:0035458 | cellular response to interferon-beta | 1/1829 | 17/10880 | 0.956343175076374 | 0.993555722009789 | 0.917780950274907 | IFITM2 | 1 | FALSE | FALSE |
| robust_down | BP | GO:0036336 | dendritic cell migration | 1/1829 | 17/10880 | 0.956343175076374 | 0.993555722009789 | 0.917780950274907 | EPS8 | 1 | FALSE | FALSE |
| robust_down | BP | GO:0036444 | calcium import into the mitochondrion | 1/1829 | 17/10880 | 0.956343175076374 | 0.993555722009789 | 0.917780950274907 | HSPA9 | 1 | FALSE | FALSE |
| robust_down | BP | GO:0045472 | response to ether | 1/1829 | 17/10880 | 0.956343175076374 | 0.993555722009789 | 0.917780950274907 | ZC3H12A | 1 | FALSE | FALSE |
| robust_down | BP | GO:0046128 | purine ribonucleoside metabolic process | 1/1829 | 17/10880 | 0.956343175076374 | 0.993555722009789 | 0.917780950274907 | ADA | 1 | FALSE | FALSE |
| robust_down | BP | GO:0048490 | anterograde synaptic vesicle transport | 1/1829 | 17/10880 | 0.956343175076374 | 0.993555722009789 | 0.917780950274907 | AP3S2 | 1 | FALSE | FALSE |
| robust_down | BP | GO:0048846 | axon extension involved in axon guidance | 1/1829 | 17/10880 | 0.956343175076374 | 0.993555722009789 | 0.917780950274907 | MEGF8 | 1 | FALSE | FALSE |
| robust_down | BP | GO:0061162 | establishment of monopolar cell polarity | 1/1829 | 17/10880 | 0.956343175076374 | 0.993555722009789 | 0.917780950274907 | RHOA | 1 | FALSE | FALSE |
| robust_down | BP | GO:0061339 | establishment or maintenance of monopolar cell polarit | 1/1829 | 17/10880 | 0.956343175076374 | 0.993555722009789 | 0.917780950274907 | RHOA | 1 | FALSE | FALSE |
| robust_down | BP | GO:0070242 | thymocyte apoptotic process | 1/1829 | 17/10880 | 0.956343175076374 | 0.993555722009789 | 0.917780950274907 | ADA | 1 | FALSE | FALSE |
| robust_down | BP | GO:0099514 | synaptic vesicle cytoskeletal transport | 1/1829 | 17/10880 | 0.956343175076374 | 0.993555722009789 | 0.917780950274907 | AP3S2 | 1 | FALSE | FALSE |
| robust_down | BP | GO:0099517 | synaptic vesicle transport along microtubule | 1/1829 | 17/10880 | 0.956343175076374 | 0.993555722009789 | 0.917780950274907 | AP3S2 | 1 | FALSE | FALSE |
| robust_down | BP | GO:1902284 | neuron projection extension involved in neuron projecti | 1/1829 | 17/10880 | 0.956343175076374 | 0.993555722009789 | 0.917780950274907 | MEGF8 | 1 | FALSE | FALSE |
| robust_down | BP | GO:1904505 | regulation of telomere maintenance in response to DN | 1/1829 | 17/10880 | 0.956343175076374 | 0.993555722009789 | 0.917780950274907 | INO80 | 1 | FALSE | FALSE |

| set | ONTOLOGY | ID | Description | GeneRatio | BgRatio | pvalue | p.adjust | qvalue | geneID | Count | contains_NPPA | contains_NPPB |
|---|---|---|---|---|---|---|---|---|---|---|---|---|
| robust_down | BP | GO:0050730 | regulation of peptidyl-tyrosine phosphorylation | 5/1829 | 53/10880 | 0.956872145773155 | 0.993673925973852 | 0.917890139265581 | GPRC5A/EGFR/HES1/ZFYVE28/ERRFI1 | 5 | FALSE | FALSE |
| robust_down | BP | GO:0051123 | RNA polymerase II preinitiation complex assembly | 5/1829 | 53/10880 | 0.956872145773155 | 0.993673925973852 | 0.917890139265581 | TAF11/MED8/THRA/TAF4B/TAF8 | 5 | FALSE | FALSE |
| robust_down | BP | GO:0001960 | negative regulation of cytokine-mediated signaling path | 6/1829 | 61/10880 | 0.957035454028378 | 0.993673925973852 | 0.917890139265581 | USP25/PPARG/OTUD4/SAMHD1/TANK/EIF4E2 | 6 | FALSE | FALSE |
| robust_down | BP | GO:0043094 | metabolic compound salvage | 4/1829 | 45/10880 | 0.957903062939452 | 0.994006556073514 | 0.918197400914016 | ADA/UCK1/SLC35C1/PDXK | 4 | FALSE | FALSE |
| robust_down | BP | GO:0050879 | multicellular organismal movement | 4/1829 | 45/10880 | 0.957903062939452 | 0.994006556073514 | 0.918197400914016 | CLN8/ADGRD1/PRKD1/VPS54 | 4 | FALSE | FALSE |
| robust_down | BP | GO:0034340 | response to type I interferon | 7/1829 | 69/10880 | 0.95793451532332 | 0.994006556073514 | 0.918197400914016 | MORC3/IFITM2/IRAK1/SAMHD1/TANK/EIF4E2/MAVS | 7 | FALSE | FALSE |
| robust_down | BP | GO:0009205 | purine ribonucleoside triphosphate metabolic process | 25/1829 | 199/10880 | 0.960734891089908 | 0.994973639976735 | 0.919090728951923 | PID1/NUPR1/EP300/ENO1/MT-ND1/SLC25A13/MT-ND2 | 25 | FALSE | FALSE |
| robust_down | BP | GO:0006940 | regulation of smooth muscle contraction | 3/1829 | 37/10880 | 0.960893983128754 | 0.994973639976735 | 0.919090728951923 | ADA/ADRA2B/RHOA | 3 | FALSE | FALSE |
| robust_down | BP | GO:0070585 | protein localization to mitochondrion | 6/1829 | 62/10880 | 0.961499900335304 | 0.994973639976735 | 0.919090728951923 | MTCH1/TOMM40/CHCHD4/TIMM50/DNAJA1/MAVS | 6 | FALSE | FALSE |
| robust_down | BP | GO:0035567 | non-canonical Wnt signaling pathway | 5/1829 | 54/10880 | 0.961616282667121 | 0.994973639976735 | 0.919090728951923 | DVL1/RAC1/DAAM2/ZNRF3/RHOA | 5 | FALSE | FALSE |
| robust_down | BP | GO:0021587 | cerebellum morphogenesis | 2/1829 | 28/10880 | 0.961691330614372 | 0.994973639976735 | 0.919090728951923 | RORA/CBLN1 | 2 | FALSE | FALSE |
| robust_down | BP | GO:0036010 | protein localization to endosome | 2/1829 | 28/10880 | 0.961691330614372 | 0.994973639976735 | 0.919090728951923 | EZR/MICALL1 | 2 | FALSE | FALSE |
| robust_down | BP | GO:0042220 | response to cocaine | 2/1829 | 28/10880 | 0.961691330614372 | 0.994973639976735 | 0.919090728951923 | SLC1A1/GPRIN3 | 2 | FALSE | FALSE |
| robust_down | BP | GO:0048483 | autonomic nervous system development | 2/1829 | 28/10880 | 0.961691330614372 | 0.994973639976735 | 0.919090728951923 | HES1/VCAM1 | 2 | FALSE | FALSE |
| robust_down | BP | GO:0051204 | protein insertion into mitochondrial membrane | 2/1829 | 28/10880 | 0.961691330614372 | 0.994973639976735 | 0.919090728951923 | MTCH1/TOMM40 | 2 | FALSE | FALSE |
| robust_down | BP | GO:0051480 | regulation of cytosolic calcium ion concentration | 2/1829 | 28/10880 | 0.961691330614372 | 0.994973639976735 | 0.919090728951923 | YWHAE/RYR2 | 2 | FALSE | FALSE |
| robust_down | BP | GO:0070841 | inclusion body assembly | 2/1829 | 28/10880 | 0.961691330614372 | 0.994973639976735 | 0.919090728951923 | MARK2/PSMC5 | 2 | FALSE | FALSE |
| robust_down | BP | GO:0000245 | spliceosomal complex assembly | 7/1829 | 70/10880 | 0.962101094883751 | 0.994973639976735 | 0.919090728951923 | PUF60/SNRNP200/SF3B2/PHF5A/SF3B1/DDX23/SETX | 7 | FALSE | FALSE |
| robust_down | BP | GO:0002183 | cytoplasmic translational initiation | 4/1829 | 46/10880 | 0.962865934540878 | 0.994973639976735 | 0.919090728951923 | EIF2B5/EIF3B/EIF3M/NCK1 | 4 | FALSE | FALSE |
| robust_down | BP | GO:0001522 | pseudouridine synthesis | 1/1829 | 18/10880 | 0.963693661386354 | 0.994973639976735 | 0.919090728951923 | RPUSD1 | 1 | FALSE | FALSE |
| robust_down | BP | GO:0007288 | sperm axoneme assembly | 1/1829 | 18/10880 | 0.963693661386354 | 0.994973639976735 | 0.919090728951923 | TTLL5 | 1 | FALSE | FALSE |
| robust_down | BP | GO:0009119 | ribonucleoside metabolic process | 1/1829 | 18/10880 | 0.963693661386354 | 0.994973639976735 | 0.919090728951923 | ADA | 1 | FALSE | FALSE |
| robust_down | BP | GO:0010669 | epithelial structure maintenance | 1/1829 | 18/10880 | 0.963693661386354 | 0.994973639976735 | 0.919090728951923 | TLR4 | 1 | FALSE | FALSE |
| robust_down | BP | GO:0016556 | mRNA modification | 1/1829 | 18/10880 | 0.963693661386354 | 0.994973639976735 | 0.919090728951923 | SYNCRIP | 1 | FALSE | FALSE |
| robust_down | BP | GO:0030318 | melanocyte differentiation | 1/1829 | 18/10880 | 0.963693661386354 | 0.994973639976735 | 0.919090728951923 | GNA11 | 1 | FALSE | FALSE |
| robust_down | BP | GO:0030813 | positive regulation of nucleotide catabolic process | 1/1829 | 18/10880 | 0.963693661386354 | 0.994973639976735 | 0.919090728951923 | PSEN1 | 1 | FALSE | FALSE |
| robust_down | BP | GO:0032528 | microvillus organization | 1/1829 | 18/10880 | 0.963693661386354 | 0.994973639976735 | 0.919090728951923 | EZR | 1 | FALSE | FALSE |
| robust_down | BP | GO:0033123 | positive regulation of purine nucleotide catabolic proces | 1/1829 | 18/10880 | 0.963693661386354 | 0.994973639976735 | 0.919090728951923 | PSEN1 | 1 | FALSE | FALSE |
| robust_down | BP | GO:0043116 | negative regulation of vascular permeability | 1/1829 | 18/10880 | 0.963693661386354 | 0.994973639976735 | 0.919090728951923 | AKAP12 | 1 | FALSE | FALSE |
| robust_down | BP | GO:0045821 | positive regulation of glycolytic process | 1/1829 | 18/10880 | 0.963693661386354 | 0.994973639976735 | 0.919090728951923 | PSEN1 | 1 | FALSE | FALSE |
| robust_down | BP | GO:0048265 | response to pain | 1/1829 | 18/10880 | 0.963693661386354 | 0.994973639976735 | 0.919090728951923 | SCN3A | 1 | FALSE | FALSE |
| robust_down | BP | GO:0033108 | mitochondrial respiratory chain complex assembly | 9/1829 | 86/10880 | 0.964490325892437 | 0.995596684560041 | 0.919666256259615 | ATF4/MT-ND1/MT-ND2/SLC25A33/CHCHD4/NDUFAF2/ | 9 | FALSE | FALSE |
| robust_down | BP | GO:0051899 | membrane depolarization | 6/1829 | 63/10880 | 0.965537642923047 | 0.995596912044209 | 0.919666466394418 | DCN/RACK1/SCN3A/GOT1/HCN2/GPD1L | 6 | FALSE | FALSE |
| robust_down | BP | GO:0007632 | visual behavior | 3/1829 | 38/10880 | 0.96592194476312 | 0.995596912044209 | 0.919666466394418 | PDE1B/MECP2/NPHP4 | 3 | FALSE | FALSE |
| robust_down | BP | GO:0050919 | negative chemotaxis | 3/1829 | 38/10880 | 0.96592194476312 | 0.995596912044209 | 0.919666466394418 | DPP4/NTN1/RHOA | 3 | FALSE | FALSE |
| robust_down | BP | GO:0051952 | regulation of amine transport | 3/1829 | 38/10880 | 0.96592194476312 | 0.995596912044209 | 0.919666466394418 | PSEN1/ADRA2B/KCNB1 | 3 | FALSE | FALSE |
| robust_down | BP | GO:0006654 | phosphatidic acid biosynthetic process | 2/1829 | 29/10880 | 0.967177624728732 | 0.995596912044209 | 0.919666466394418 | GPAT4/LPIN1 | 2 | FALSE | FALSE |
| robust_down | BP | GO:0048199 | vesicle targeting, to, from or within Golgi | 2/1829 | 29/10880 | 0.967177624728732 | 0.995596912044209 | 0.919666466394418 | PREB/SEC16A | 2 | FALSE | FALSE |
| robust_down | BP | GO:0120316 | sperm flagellum assembly | 2/1829 | 29/10880 | 0.967177624728732 | 0.995596912044209 | 0.919666466394418 | TTLL5/POC1B | 2 | FALSE | FALSE |
| robust_down | BP | GO:0001836 | release of cytochrome c from mitochondria | 4/1829 | 47/10880 | 0.967280725770541 | 0.995596912044209 | 0.919666466394418 | SMAD3/TIMM50/PLAUR/BNIP3 | 4 | FALSE | FALSE |
| robust_down | BP | GO:1903008 | organelle disassembly | 7/1829 | 72/10880 | 0.969331381960863 | 0.995596912044209 | 0.919666466394418 | RACK1/STX5/MTIF3/MRRF/PLIN2/PELO/EIF4E2 | 7 | FALSE | FALSE |
| robust_down | BP | GO:0001516 | prostaglandin biosynthetic process | 1/1829 | 19/10880 | 0.969807111333358 | 0.995596912044209 | 0.919666466394418 | SIRT1 | 1 | FALSE | FALSE |
| robust_down | BP | GO:0002052 | positive regulation of neuroblast proliferation | 1/1829 | 19/10880 | 0.969807111333358 | 0.995596912044209 | 0.919666466394418 | KDM1A | 1 | FALSE | FALSE |
| robust_down | BP | GO:0002396 | MHC protein complex assembly | 1/1829 | 19/10880 | 0.969807111333358 | 0.995596912044209 | 0.919666466394418 | PDIA3 | 1 | FALSE | FALSE |
| robust_down | BP | GO:0002501 | peptide antigen assembly with MHC protein complex | 1/1829 | 19/10880 | 0.969807111333358 | 0.995596912044209 | 0.919666466394418 | PDIA3 | 1 | FALSE | FALSE |
| robust_down | BP | GO:0002837 | regulation of immune response to tumor cell | 1/1829 | 19/10880 | 0.969807111333358 | 0.995596912044209 | 0.919666466394418 | NECTIN2 | 1 | FALSE | FALSE |
| robust_down | BP | GO:0006123 | mitochondrial electron transport, cytochrome c to oxyg | 1/1829 | 19/10880 | 0.969807111333358 | 0.995596912044209 | 0.919666466394418 | COX6A1 | 1 | FALSE | FALSE |
| robust_down | BP | GO:0010804 | negative regulation of tumor necrosis factor-mediated s | 1/1829 | 19/10880 | 0.969807111333358 | 0.995596912044209 | 0.919666466394418 | TANK | 1 | FALSE | FALSE |
| robust_down | BP | GO:0016078 | tRNA decay | 1/1829 | 19/10880 | 0.969807111333358 | 0.995596912044209 | 0.919666466394418 | METTL1 | 1 | FALSE | FALSE |
| robust_down | BP | GO:0019883 | antigen processing and presentation of endogenous anti | 1/1829 | 19/10880 | 0.969807111333358 | 0.995596912044209 | 0.919666466394418 | AZGP1 | 1 | FALSE | FALSE |
| robust_down | BP | GO:0032011 | ARF protein signal transduction | 1/1829 | 19/10880 | 0.969807111333358 | 0.995596912044209 | 0.919666466394418 | GIT1 | 1 | FALSE | FALSE |
| robust_down | BP | GO:0032012 | regulation of ARF protein signal transduction | 1/1829 | 19/10880 | 0.969807111333358 | 0.995596912044209 | 0.919666466394418 | GIT1 | 1 | FALSE | FALSE |
| robust_down | BP | GO:0032211 | negative regulation of telomere maintenance via telome | 1/1829 | 19/10880 | 0.969807111333358 | 0.995596912044209 | 0.919666466394418 | HNRNPU | 1 | FALSE | FALSE |
| robust_down | BP | GO:0035336 | long-chain fatty-acyl-CoA metabolic process | 1/1829 | 19/10880 | 0.969807111333358 | 0.995596912044209 | 0.919666466394418 | ACSL1 | 1 | FALSE | FALSE |
| robust_down | BP | GO:0038095 | Fc-epsilon receptor signaling pathway | 1/1829 | 19/10880 | 0.969807111333358 | 0.995596912044209 | 0.919666466394418 | SOS1 | 1 | FALSE | FALSE |
| robust_down | BP | GO:0045652 | regulation of megakaryocyte differentiation | 1/1829 | 19/10880 | 0.969807111333358 | 0.995596912044209 | 0.919666466394418 | GATA2 | 1 | FALSE | FALSE |
| robust_down | BP | GO:0060512 | prostate gland morphogenesis | 1/1829 | 19/10880 | 0.969807111333358 | 0.995596912044209 | 0.919666466394418 | MMP2 | 1 | FALSE | FALSE |
| robust_down | BP | GO:0060740 | prostate gland epithelium morphogenesis | 1/1829 | 19/10880 | 0.969807111333358 | 0.995596912044209 | 0.919666466394418 | MMP2 | 1 | FALSE | FALSE |
| robust_down | BP | GO:0097062 | dendritic spine maintenance | 1/1829 | 19/10880 | 0.969807111333358 | 0.995596912044209 | 0.919666466394418 | ITGA3 | 1 | FALSE | FALSE |
| robust_down | BP | GO:0006091 | generation of precursor metabolites and energy | 53/1829 | 392/10880 | 0.970019196340732 | 0.995596912044209 | 0.919666466394418 | PID1/IRS1/NUPR1/AIFM2/IRS2/EP300/ACACB/ENO1/G | 53 | FALSE | FALSE |
| robust_down | BP | GO:0140053 | mitochondrial gene expression | 19/1829 | 161/10880 | 0.970093556253439 | 0.995596912044209 | 0.919666466394418 | MTIF3/MRPL36/MRPL34/MRPS5/MRPS25/KANSL1/MTO | 19 | FALSE | FALSE |
| robust_down | BP | GO:0007605 | sensory perception of sound | 9/1829 | 88/10880 | 0.970789248556435 | 0.99586733661297 | 0.91991626669469 | SPRY2/MYO7A/TMEM63B/NPR2/TUB/SPNS2/LARGE1/TI | 9 | FALSE | FALSE |

| set | ONTOLOGY | ID | Description | GeneRatio | BgRatio | pvalue | p.adjust | qvalue | geneID | Count | contains_NPPA | contains_NPPB |
|---|---|---|---|---|---|---|---|---|---|---|---|---|
| robust_down | BP | GO:0170040 | proteinogenic amino acid catabolic process | 4/1829 | 48/10880 | 0.971202070172012 | 0.99586733661297 | 0.91991626669469 | GLUL/SHMT1/GLUD1/GOT1 | 4 | FALSE | FALSE |
| robust_down | BP | GO:0001912 | positive regulation of leukocyte mediated cytotoxicity | 2/1829 | 30/10880 | 0.971903131346133 | 0.99586733661297 | 0.91991626669469 | AZGP1/NECTIN2 | 2 | FALSE | FALSE |
| robust_down | BP | GO:0010880 | regulation of release of sequestered calcium ion into cy | 2/1829 | 30/10880 | 0.971903131346133 | 0.99586733661297 | 0.91991626669469 | JPH1/RYR2 | 2 | FALSE | FALSE |
| robust_down | BP | GO:0043173 | nucleotide salvage | 2/1829 | 30/10880 | 0.971903131346133 | 0.99586733661297 | 0.91991626669469 | ADA/UCK1 | 2 | FALSE | FALSE |
| robust_down | BP | GO:0060416 | response to growth hormone | 2/1829 | 30/10880 | 0.971903131346133 | 0.99586733661297 | 0.91991626669469 | STAT6/PTK2 | 2 | FALSE | FALSE |
| robust_down | BP | GO:0090151 | establishment of protein localization to mitochondrial | 2/1829 | 30/10880 | 0.971903131346133 | 0.99586733661297 | 0.91991626669469 | MTCH1/TOMM40 | 2 | FALSE | FALSE |
| robust_down | BP | GO:1902692 | regulation of neuroblast proliferation | 2/1829 | 30/10880 | 0.971903131346133 | 0.99586733661297 | 0.91991626669469 | GATA2/KDM1A | 2 | FALSE | FALSE |
| robust_down | BP | GO:0106027 | neuron projection organization | 7/1829 | 73/10880 | 0.972452563078889 | 0.995874324527971 | 0.9199227216676 | BAIAP2/LZTS3/DVL1/DBN1/ARHGAP44/PSEN1/ITGA3 | 7 | FALSE | FALSE |
| robust_down | BP | GO:0097061 | dendritic spine organization | 6/1829 | 65/10880 | 0.972473313676555 | 0.995874324527971 | 0.9199227216676 | BAIAP2/LZTS3/DVL1/DBN1/ARHGAP44/ITGA3 | 6 | FALSE | FALSE |
| robust_down | BP | GO:0007286 | spermatid development | 11/1829 | 104/10880 | 0.97301497736534 | 0.995874324527971 | 0.9199227216676 | TTLL5/PTCH1/YTHDC2/EPC1/KDM3A/TBC1D20/POC1B/[illegible] | 11 | FALSE | FALSE |
| robust_down | BP | GO:0007405 | neuroblast proliferation | 4/1829 | 49/10880 | 0.974680115373789 | 0.995874324527971 | 0.9199227216676 | GATA2/KDM1A/DAGLA/SOX5 | 4 | FALSE | FALSE |
| robust_down | BP | GO:0002834 | regulation of response to tumor cell | 1/1829 | 20/10880 | 0.974891614912337 | 0.995874324527971 | 0.9199227216676 | NECTIN2 | 1 | FALSE | FALSE |
| robust_down | BP | GO:0006418 | tRNA aminoacylation for protein translation | 1/1829 | 20/10880 | 0.974891614912337 | 0.995874324527971 | 0.9199227216676 | FARSA | 1 | FALSE | FALSE |
| robust_down | BP | GO:0007129 | homologous chromosome pairing at meiosis | 1/1829 | 20/10880 | 0.974891614912337 | 0.995874324527971 | 0.9199227216676 | BAG6 | 1 | FALSE | FALSE |
| robust_down | BP | GO:0032410 | negative regulation of transporter activity | 1/1829 | 20/10880 | 0.974891614912337 | 0.995874324527971 | 0.9199227216676 | FMR1 | 1 | FALSE | FALSE |
| robust_down | BP | GO:0036498 | IRE1-mediated unfolded protein response | 1/1829 | 20/10880 | 0.974891614912337 | 0.995874324527971 | 0.9199227216676 | XBP1 | 1 | FALSE | FALSE |
| robust_down | BP | GO:0046716 | muscle cell cellular homeostasis | 1/1829 | 20/10880 | 0.974891614912337 | 0.995874324527971 | 0.9199227216676 | LARGE1 | 1 | FALSE | FALSE |
| robust_down | BP | GO:0050901 | leukocyte tethering or rolling | 1/1829 | 20/10880 | 0.974891614912337 | 0.995874324527971 | 0.9199227216676 | VCAM1 | 1 | FALSE | FALSE |
| robust_down | BP | GO:0060307 | regulation of ventricular cardiac muscle cell membrane r | 1/1829 | 20/10880 | 0.974891614912337 | 0.995874324527971 | 0.9199227216676 | AKAP9 | 1 | FALSE | FALSE |
| robust_down | BP | GO:0086012 | membrane depolarization during cardiac muscle cell acti | 1/1829 | 20/10880 | 0.974891614912337 | 0.995874324527971 | 0.9199227216676 | HCN2 | 1 | FALSE | FALSE |
| robust_down | BP | GO:1902774 | late endosome to lysosome transport | 1/1829 | 20/10880 | 0.974891614912337 | 0.995874324527971 | 0.9199227216676 | CHMP3 | 1 | FALSE | FALSE |
| robust_down | BP | GO:1904037 | positive regulation of epithelial cell apoptotic process | 1/1829 | 20/10880 | 0.974891614912337 | 0.995874324527971 | 0.9199227216676 | GSN | 1 | FALSE | FALSE |
| robust_down | BP | GO:1904263 | positive regulation of TORC1 signaling | 6/1829 | 66/10880 | 0.975435790735 | 0.995874324527971 | 0.9199227216676 | EP300/RHEB/USP32/FNIP2/SEH1L/PIM1 | 6 | FALSE | FALSE |
| robust_down | BP | GO:2000144 | positive regulation of DNA-templated transcription initia | 6/1829 | 66/10880 | 0.975435790735 | 0.995874324527971 | 0.9199227216676 | TAF11/MED8/TAF4B/SETX/TAF8/NFKBIA | 6 | FALSE | FALSE |
| robust_down | BP | GO:0031110 | regulation of microtubule polymerization or depolymeri[illegible] | 8/1829 | 82/10880 | 0.975529418804848 | 0.995874324527971 | 0.9199227216676 | CDK5RAP2/AKAP9/RAC1/MECP2/TUBB4A/HAUS2/MET/[illegible] | 8 | FALSE | FALSE |
| robust_down | BP | GO:0014808 | release of sequestered calcium ion into cytosol by sarco | 2/1829 | 31/10880 | 0.97596843370197 | 0.995874324527971 | 0.9199227216676 | JPH1/RYR2 | 2 | FALSE | FALSE |
| robust_down | BP | GO:0031343 | positive regulation of cell killing | 2/1829 | 31/10880 | 0.97596843370197 | 0.995874324527971 | 0.9199227216676 | AZGP1/NECTIN2 | 2 | FALSE | FALSE |
| robust_down | BP | GO:0070269 | pyroptotic inflammatory response | 2/1829 | 31/10880 | 0.97596843370197 | 0.995874324527971 | 0.9199227216676 | DHX9/ZDHHC9 | 2 | FALSE | FALSE |
| robust_down | BP | GO:0007281 | germ cell development | 24/1829 | 200/10880 | 0.977134611251973 | 0.996602409104002 | 0.920595277961391 | TTLL5/PTCH1/MTA2/RARA/MARF1/PAQR5/YTHDC2/EPC | 24 | FALSE | FALSE |
| robust_down | BP | GO:0006282 | regulation of DNA repair | 23/1829 | 193/10880 | 0.977200740067217 | 0.996602409104002 | 0.920595277961391 | EGFR/KDM1A/CREBBP/EPC1/RIF1/RNF169/USP1/SIRT1 | 23 | FALSE | FALSE |
| robust_down | BP | GO:0050773 | regulation of dendrite development | 7/1829 | 75/10880 | 0.977837956845686 | 0.996602409104002 | 0.920595277961391 | PARP6/BAIAP2/PPP3CA/ANKRD27/DBN1/NFATC4/MARK | 7 | FALSE | FALSE |
| robust_down | BP | GO:0044782 | cilium organization | 35/1829 | 277/10880 | 0.978326586809409 | 0.996602409104002 | 0.920595277961391 | GSN/TTLL5/SPATA6/WDR19/SSNA1/LPAR1/LAMA5/PTPN | 35 | FALSE | FALSE |
| robust_down | BP | GO:0002710 | negative regulation of T cell mediated immunity | 1/1829 | 21/10880 | 0.979120273874154 | 0.996602409104002 | 0.920595277961391 | NCKAP1L | 1 | FALSE | FALSE |
| robust_down | BP | GO:0034508 | centromere complex assembly | 1/1829 | 21/10880 | 0.979120273874154 | 0.996602409104002 | 0.920595277961391 | ITGB3BP | 1 | FALSE | FALSE |
| robust_down | BP | GO:0042278 | purine nucleoside metabolic process | 1/1829 | 21/10880 | 0.979120273874154 | 0.996602409104002 | 0.920595277961391 | ADA | 1 | FALSE | FALSE |
| robust_down | BP | GO:0071786 | endoplasmic reticulum tubular network organization | 1/1829 | 21/10880 | 0.979120273874154 | 0.996602409104002 | 0.920595277961391 | ATL3 | 1 | FALSE | FALSE |
| robust_down | BP | GO:1990806 | ligand-gated ion channel signaling pathway | 1/1829 | 21/10880 | 0.979120273874154 | 0.996602409104002 | 0.920595277961391 | GNA11 | 1 | FALSE | FALSE |
| robust_down | BP | GO:0006479 | protein methylation | 2/1829 | 32/10880 | 0.9794618183257 | 0.996602409104002 | 0.920595277961391 | EHMT1/SETD6 | 2 | FALSE | FALSE |
| robust_down | BP | GO:0008213 | protein alkylation | 2/1829 | 32/10880 | 0.9794618183257 | 0.996602409104002 | 0.920595277961391 | EHMT1/SETD6 | 2 | FALSE | FALSE |
| robust_down | BP | GO:1903514 | release of sequestered calcium ion into cytosol by endo | 2/1829 | 32/10880 | 0.9794618183257 | 0.996602409104002 | 0.920595277961391 | JPH1/RYR2 | 2 | FALSE | FALSE |
| robust_down | BP | GO:2001239 | regulation of extrinsic apoptotic signaling pathway in ab | 2/1829 | 32/10880 | 0.9794618183257 | 0.996602409104002 | 0.920595277961391 | KLF4/RIPK1 | 2 | FALSE | FALSE |
| robust_down | BP | GO:0006289 | nucleotide-excision repair | 7/1829 | 76/10880 | 0.980149576330555 | 0.996602409104002 | 0.920595277961391 | POLE/SIRT1/ACTB/LIG4/SMARCD2/ARID1B/RAD23A | 7 | FALSE | FALSE |
| robust_down | BP | GO:0009201 | ribonucleoside triphosphate biosynthetic process | 8/1829 | 84/10880 | 0.980167096493798 | 0.996602409104002 | 0.920595277961391 | PID1/ENO1/MT-ND1/SLC25A13/MT-ND2/UCK1/MT-ND6 | 8 | FALSE | FALSE |
| robust_down | BP | GO:0170035 | L-amino acid catabolic process | 4/1829 | 51/10880 | 0.98048571226872 | 0.996602409104002 | 0.920595277961391 | GLUL/SHMT1/GLUD1/GOT1 | 4 | FALSE | FALSE |
| robust_down | BP | GO:0009063 | amino acid catabolic process | 6/1829 | 68/10880 | 0.980495099267232 | 0.996602409104002 | 0.920595277961391 | BCAT1/GLUL/SHMT1/GLUD1/GOT1/BCKDHB | 6 | FALSE | FALSE |
| robust_down | BP | GO:0035194 | regulatory ncRNA-mediated post-transcriptional gene sil | 6/1829 | 68/10880 | 0.980495099267232 | 0.996602409104002 | 0.920595277961391 | RIPK1/ZFP36/FMR1/DHX9/DCAF12/EIF4E2 | 6 | FALSE | FALSE |
| robust_down | BP | GO:0015837 | amine transport | 3/1829 | 42/10880 | 0.980550012450473 | 0.996602409104002 | 0.920595277961391 | PSEN1/ADRA2B/KCNB1 | 3 | FALSE | FALSE |
| robust_down | BP | GO:0044458 | motile cilium assembly | 3/1829 | 42/10880 | 0.980550012450473 | 0.996602409104002 | 0.920595277961391 | TTLL5/SPATA6/POC1B | 3 | FALSE | FALSE |
| robust_down | BP | GO:0022618 | protein-RNA complex assembly | 21/1829 | 182/10880 | 0.982031140172013 | 0.997610720316195 | 0.921526689055907 | PRPF8/PUF60/EIF3B/RPL5/EIF3M/SNRNP200/SART1/RP | 21 | FALSE | FALSE |
| robust_down | BP | GO:0006851 | mitochondrial calcium ion transmembrane transport | 1/1829 | 22/10880 | 0.982637081967365 | 0.997610720316195 | 0.921526689055907 | HSPA9 | 1 | FALSE | FALSE |
| robust_down | BP | GO:0010881 | regulation of cardiac muscle contraction by regulation o | 1/1829 | 22/10880 | 0.982637081967365 | 0.997610720316195 | 0.921526689055907 | RYR2 | 1 | FALSE | FALSE |
| robust_down | BP | GO:0044346 | fibroblast apoptotic process | 1/1829 | 22/10880 | 0.982637081967365 | 0.997610720316195 | 0.921526689055907 | NUPR1 | 1 | FALSE | FALSE |
| robust_down | BP | GO:1901659 | glycosyl compound biosynthetic process | 1/1829 | 22/10880 | 0.982637081967365 | 0.997610720316195 | 0.921526689055907 | ADA | 1 | FALSE | FALSE |
| robust_down | BP | GO:0050954 | sensory perception of mechanical stimulus | 10/1829 | 101/10880 | 0.982703670934408 | 0.997610720316195 | 0.921526689055907 | SPRY2/MYO7A/TMEM87A/TMEM63B/NPR2/TUB/SPNS2 | 10 | FALSE | FALSE |
| robust_down | BP | GO:0032890 | regulation of organic acid transport | 3/1829 | 43/10880 | 0.983134427294759 | 0.997656346510058 | 0.92156883551094 | IRS2/ACSL1/PSEN1 | 3 | FALSE | FALSE |
| robust_down | BP | GO:0046328 | regulation of JNK cascade | 11/1829 | 109/10880 | 0.983184375740355 | 0.997656346510058 | 0.92156883551094 | LTBR/RIPK1/MAP3K5/SDCBP/SH3RF1/ITCH/TLR4/AIDA/[illegible] | 11 | FALSE | FALSE |
| robust_down | BP | GO:0009206 | purine ribonucleoside triphosphate biosynthetic process | 7/1829 | 78/10880 | 0.984117277639827 | 0.997656346510058 | 0.92156883551094 | PID1/ENO1/MT-ND1/SLC25A13/MT-ND2/MT-ND6/IMPD | 7 | FALSE | FALSE |
| robust_down | BP | GO:0000966 | RNA 5'-end processing | 2/1829 | 34/10880 | 0.985032147465859 | 0.997656346510058 | 0.92156883551094 | TBL3/RPP25 | 2 | FALSE | FALSE |
| robust_down | BP | GO:0008542 | visual learning | 2/1829 | 34/10880 | 0.985032147465859 | 0.997656346510058 | 0.92156883551094 | PDE1B/MECP2 | 2 | FALSE | FALSE |
| robust_down | BP | GO:0048489 | synaptic vesicle transport | 3/1829 | 44/10880 | 0.985388203254176 | 0.997656346510058 | 0.92156883551094 | AP3S2/KIF5C/HTT | 3 | FALSE | FALSE |
| robust_down | BP | GO:0090497 | mesenchymal cell migration | 3/1829 | 44/10880 | 0.985388203254176 | 0.997656346510058 | 0.92156883551094 | LAMA5/TPBG/CORO1C | 3 | FALSE | FALSE |
| robust_down | BP | GO:0060261 | positive regulation of transcription initiation by RNA pol | 5/1829 | 62/10880 | 0.985447432854057 | 0.997656346510058 | 0.92156883551094 | TAF11/MED8/TAF4B/TAF8/NFKBIA | 5 | FALSE | FALSE |

| set | ONTOLOGY | ID | Description | GeneRatio | BgRatio | pvalue | p.adjust | qvalue | geneID | Count | contains_NPPA | contains_NPPB |
|---|---|---|---|---|---|---|---|---|---|---|---|---|
| robust_down | BP | GO:0001736 | establishment of planar polarity | 1/1829 | 23/10880 | 0.985561817377356 | 0.997656346510058 | 0.92156883551094 | DLG3 | 1 | FALSE | FALSE |
| robust_down | BP | GO:0007164 | establishment of tissue polarity | 1/1829 | 23/10880 | 0.985561817377356 | 0.997656346510058 | 0.92156883551094 | DLG3 | 1 | FALSE | FALSE |
| robust_down | BP | GO:0014912 | negative regulation of smooth muscle cell migration | 1/1829 | 23/10880 | 0.985561817377356 | 0.997656346510058 | 0.92156883551094 | GNA12 | 1 | FALSE | FALSE |
| robust_down | BP | GO:0043267 | negative regulation of potassium ion transport | 1/1829 | 23/10880 | 0.985561817377356 | 0.997656346510058 | 0.92156883551094 | ATF4 | 1 | FALSE | FALSE |
| robust_down | BP | GO:0072525 | pyridine-containing compound biosynthetic process | 1/1829 | 23/10880 | 0.985561817377356 | 0.997656346510058 | 0.92156883551094 | PDXK | 1 | FALSE | FALSE |
| robust_down | BP | GO:1901605 | alpha-amino acid metabolic process | 13/1829 | 126/10880 | 0.985748138197115 | 0.997656346510058 | 0.92156883551094 | ATF4/MPST/GLUL/MECP2/SHMT1/GLUD1/MTHFR/GOT1 | 13 | FALSE | FALSE |
| robust_down | BP | GO:0009145 | purine nucleoside triphosphate biosynthetic process | 7/1829 | 79/10880 | 0.985811488029602 | 0.997656346510058 | 0.92156883551094 | PID1/ENO1/MT-ND1/SLC25A13/MT-ND2/MT-ND6/IMPD | 7 | FALSE | FALSE |
| robust_down | BP | GO:0043414 | macromolecule methylation | 10/1829 | 103/10880 | 0.985846325718847 | 0.997656346510058 | 0.92156883551094 | EHMT1/TRMT2B/TRMT44/TRMT61A/METTL1/MTO1/FB | 10 | FALSE | FALSE |
| robust_down | BP | GO:0015980 | energy derivation by oxidation of organic compounds | 44/1829 | 346/10880 | 0.986277480883952 | 0.997717356910388 | 0.921625192876663 | PID1/IRS1/NUPR1/AIFM2/IRS2/EP300/ENO1/GFPT2/M | 44 | FALSE | FALSE |
| robust_down | BP | GO:0006754 | ATP biosynthetic process | 6/1829 | 71/10880 | 0.986293851368429 | 0.997717356910388 | 0.921625192876663 | PID1/ENO1/MT-ND1/SLC25A13/MT-ND2/MT-ND6 | 6 | FALSE | FALSE |
| robust_down | BP | GO:0060271 | cilium assembly | 31/1829 | 257/10880 | 0.986794601744822 | 0.998003512402686 | 0.921889524361883 | GSN/TTLL5/SPATA6/WDR19/LPAR1/LAMA5/PTPN23/CE[illegible] | 31 | FALSE | FALSE |
| robust_down | BP | GO:0003009 | skeletal muscle contraction | 2/1829 | 35/10880 | 0.987235349470505 | 0.998003512402686 | 0.921889524361883 | ADGRD1/PRKD1 | 2 | FALSE | FALSE |
| robust_down | BP | GO:0017004 | cytochrome complex assembly | 2/1829 | 35/10880 | 0.987235349470505 | 0.998003512402686 | 0.921889524361883 | SLC25A33/OCIAD2 | 2 | FALSE | FALSE |
| robust_down | BP | GO:1905330 | regulation of morphogenesis of an epithelium | 3/1829 | 45/10880 | 0.98735142756237 | 0.998003512402686 | 0.921889524361883 | LGR4/FKBPL/MMRN2 | 3 | FALSE | FALSE |
| robust_down | BP | GO:0046330 | positive regulation of JNK cascade | 6/1829 | 72/10880 | 0.987835894041845 | 0.998261503029005 | 0.92212783900991 | LTBR/RIPK1/MAP3K5/SDCBP/SH3RF1/TLR4 | 6 | FALSE | FALSE |
| robust_down | BP | GO:0032261 | purine nucleotide salvage | 1/1829 | 24/10880 | 0.987994113224903 | 0.998261503029005 | 0.92212783900991 | ADA | 1 | FALSE | FALSE |
| robust_down | BP | GO:0016441 | post-transcriptional gene silencing | 6/1829 | 73/10880 | 0.98921350576987 | 0.999092605564056 | 0.922895556469029 | RIPK1/ZFP36/FMR1/DHX9/DCAF12/EIF4E2 | 6 | FALSE | FALSE |
| robust_down | BP | GO:1901606 | alpha-amino acid catabolic process | 4/1829 | 56/10880 | 0.989986598991109 | 0.999092605564056 | 0.922895556469029 | GLUL/SHMT1/GLUD1/GOT1 | 4 | FALSE | FALSE |
| robust_down | BP | GO:0045143 | homologous chromosome segregation | 1/1829 | 25/10880 | 0.990016844148968 | 0.999092605564056 | 0.922895556469029 | BAG6 | 1 | FALSE | FALSE |
| robust_down | BP | GO:0051955 | regulation of amino acid transport | 1/1829 | 25/10880 | 0.990016844148968 | 0.999092605564056 | 0.922895556469029 | PSEN1 | 1 | FALSE | FALSE |
| robust_down | BP | GO:0085020 | protein K6-linked ubiquitination | 1/1829 | 25/10880 | 0.990016844148968 | 0.999092605564056 | 0.922895556469029 | MDC1 | 1 | FALSE | FALSE |
| robust_down | BP | GO:0006120 | mitochondrial electron transport, NADH to ubiquinone | 3/1829 | 47/10880 | 0.990544649046079 | 0.999092605564056 | 0.922895556469029 | MT-ND1/MT-ND2/MT-ND6 | 3 | FALSE | FALSE |
| robust_down | BP | GO:0009116 | nucleoside metabolic process | 2/1829 | 37/10880 | 0.990734261180991 | 0.999092605564056 | 0.922895556469029 | DPYD/ADA | 2 | FALSE | FALSE |
| robust_down | BP | GO:0031124 | mRNA 3'-end processing | 2/1829 | 37/10880 | 0.990734261180991 | 0.999092605564056 | 0.922895556469029 | SSU72/WDR33 | 2 | FALSE | FALSE |
| robust_down | BP | GO:0060688 | regulation of morphogenesis of a branching structure | 2/1829 | 37/10880 | 0.990734261180991 | 0.999092605564056 | 0.922895556469029 | LGR4/FKBPL | 2 | FALSE | FALSE |
| robust_down | BP | GO:0071826 | protein-RNA complex organization | 21/1829 | 191/10880 | 0.991157887660811 | 0.999092605564056 | 0.922895556469029 | PRPF8/PUF60/EIF3B/RPL5/EIF3M/SNRNP200/SART1/RP | 21 | FALSE | FALSE |
| robust_down | BP | GO:0043954 | cellular component maintenance | 4/1829 | 57/10880 | 0.99125969816889 | 0.999092605564056 | 0.922895556469029 | NLGN2/CBLN1/GIT1/ITGA3 | 4 | FALSE | FALSE |
| robust_down | BP | GO:0007254 | JNK cascade | 14/1829 | 139/10880 | 0.991366509626309 | 0.999092605564056 | 0.922895556469029 | LTBR/RIPK1/SMAD3/DAXX/MAP3K5/SDCBP/IRAK1/SH3R | 14 | FALSE | FALSE |
| robust_down | BP | GO:0051261 | protein depolymerization | 8/1829 | 92/10880 | 0.991724336231376 | 0.999092605564056 | 0.922895556469029 | GSN/EPS8/TMOD3/TMOD1/SPTBN1/TRIOBP/ADD1/FLII | 8 | FALSE | FALSE |
| robust_down | BP | GO:0032543 | mitochondrial translation | 12/1829 | 124/10880 | 0.991729785682833 | 0.999092605564056 | 0.922895556469029 | MTIF3/MRPL36/MRPL34/MRPS5/MRPS25/ALKBH1/MRP | 12 | FALSE | FALSE |
| robust_down | BP | GO:0048002 | antigen processing and presentation of peptide antigen | 3/1829 | 48/10880 | 0.99183415430435 | 0.999092605564056 | 0.922895556469029 | AZGP1/PDIA3/MPEG1 | 3 | FALSE | FALSE |
| robust_down | BP | GO:0006399 | tRNA metabolic process | 18/1829 | 170/10880 | 0.991974248271282 | 0.999092605564056 | 0.922895556469029 | DUS1L/TSEN2/TRMT2B/TRMT44/GON7/GTF3C2/TRMT6 | 18 | FALSE | FALSE |
| robust_down | BP | GO:0090199 | regulation of release of cytochrome c from mitochondria | 2/1829 | 38/10880 | 0.992112723204206 | 0.999092605564056 | 0.922895556469029 | PLAUR/BNIP3 | 2 | FALSE | FALSE |
| robust_down | BP | GO:0042776 | proton motive force-driven mitochondrial ATP synthesis | 3/1829 | 49/10880 | 0.992952895973734 | 0.999743312417478 | 0.923496636349155 | MT-ND1/MT-ND2/MT-ND6 | 3 | FALSE | FALSE |
| robust_down | BP | GO:0046034 | ATP metabolic process | 19/1829 | 180/10880 | 0.99355485862184 | 0.999929780059044 | 0.923668882802455 | PID1/NUPR1/EP300/ENO1/MT-ND1/SLC25A13/MT-ND2 | 19 | FALSE | FALSE |
| robust_down | BP | GO:0015986 | proton motive force-driven ATP synthesis | 3/1829 | 50/10880 | 0.993922608929076 | 0.999929780059044 | 0.923668882802455 | MT-ND1/MT-ND2/MT-ND6 | 3 | FALSE | FALSE |
| robust_down | BP | GO:0043101 | purine-containing compound salvage | 1/1829 | 28/10880 | 0.994260949722161 | 0.999929780059044 | 0.923668882802455 | ADA | 1 | FALSE | FALSE |
| robust_down | BP | GO:0007007 | inner mitochondrial membrane organization | 2/1829 | 40/10880 | 0.994294404870371 | 0.999929780059044 | 0.923668882802455 | TMEM11/HSPA9 | 2 | FALSE | FALSE |
| robust_down | BP | GO:0170039 | proteinogenic amino acid metabolic process | 9/1829 | 104/10880 | 0.994565730859788 | 0.999929780059044 | 0.923668882802455 | ATF4/GLUL/MECP2/SHMT1/GLUD1/MTHFR/GOT1/MTH[illegible] | 9 | FALSE | FALSE |
| robust_down | BP | GO:0014033 | neural crest cell differentiation | 5/1829 | 70/10880 | 0.994788446060163 | 0.999929780059044 | 0.923668882802455 | HES1/LAMA5/SMAD4/CORO1C/RDH10 | 5 | FALSE | FALSE |
| robust_down | BP | GO:0014032 | neural crest cell development | 4/1829 | 61/10880 | 0.994965069065885 | 0.999929780059044 | 0.923668882802455 | HES1/LAMA5/CORO1C/RDH10 | 4 | FALSE | FALSE |
| robust_down | BP | GO:0001755 | neural crest cell migration | 2/1829 | 42/10880 | 0.99588109514471 | 0.999929780059044 | 0.923668882802455 | LAMA5/CORO1C | 2 | FALSE | FALSE |
| robust_down | BP | GO:0006099 | tricarboxylic acid cycle | 1/1829 | 30/10880 | 0.996032524431929 | 0.999929780059044 | 0.923668882802455 | OGDH | 1 | FALSE | FALSE |
| robust_down | BP | GO:0043462 | regulation of ATP-dependent activity | 1/1829 | 30/10880 | 0.996032524431929 | 0.999929780059044 | 0.923668882802455 | HNRNPU | 1 | FALSE | FALSE |
| robust_down | BP | GO:0031146 | SCF-dependent proteasomal ubiquitin-dependent protei | 3/1829 | 53/10880 | 0.996117422721825 | 0.999929780059044 | 0.923668882802455 | FBXW5/AMN1/FBXL5 | 3 | FALSE | FALSE |
| robust_down | BP | GO:0035150 | regulation of tube size | 8/1829 | 99/10880 | 0.996297376633034 | 0.999929780059044 | 0.923668882802455 | MMP2/AGTR1/ADRA2B/RAP1GDS1/ECE1/KCNJ8/RHOA/ | 8 | FALSE | FALSE |
| robust_down | BP | GO:0035296 | regulation of tube diameter | 8/1829 | 99/10880 | 0.996297376633034 | 0.999929780059044 | 0.923668882802455 | MMP2/AGTR1/ADRA2B/RAP1GDS1/ECE1/KCNJ8/RHOA/ | 8 | FALSE | FALSE |
| robust_down | BP | GO:0097746 | blood vessel diameter maintenance | 8/1829 | 99/10880 | 0.996297376633034 | 0.999929780059044 | 0.923668882802455 | MMP2/AGTR1/ADRA2B/RAP1GDS1/ECE1/KCNJ8/RHOA/ | 8 | FALSE | FALSE |
| robust_down | BP | GO:0051865 | protein autoubiquitination | 4/1829 | 64/10880 | 0.99669535072358 | 0.999929780059044 | 0.923668882802455 | SASH1/RNF220/SH3RF1/ITCH | 4 | FALSE | FALSE |
| robust_down | BP | GO:0002478 | antigen processing and presentation of exogenous pepti | 1/1829 | 31/10880 | 0.996701327456261 | 0.999929780059044 | 0.923668882802455 | MPEG1 | 1 | FALSE | FALSE |
| robust_down | BP | GO:0050731 | positive regulation of peptidyl-tyrosine phosphorylation | 1/1829 | 31/10880 | 0.996701327456261 | 0.999929780059044 | 0.923668882802455 | HES1 | 1 | FALSE | FALSE |
| robust_down | BP | GO:0030199 | collagen fibril organization | 3/1829 | 55/10880 | 0.997128882588312 | 0.999929780059044 | 0.923668882802455 | ANXA2/COL5A3/TGFBR1 | 3 | FALSE | FALSE |
| robust_down | BP | GO:0048864 | stem cell development | 4/1829 | 65/10880 | 0.997131855116257 | 0.999929780059044 | 0.923668882802455 | HES1/LAMA5/CORO1C/RDH10 | 4 | FALSE | FALSE |
| robust_down | BP | GO:0001578 | microtubule bundle formation | 3/1829 | 56/10880 | 0.997533162791927 | 0.999929780059044 | 0.923668882802455 | TTLL5/TPPP/CDK5RAP2 | 3 | FALSE | FALSE |
| robust_down | BP | GO:0170033 | L-amino acid metabolic process | 9/1829 | 111/10880 | 0.997542804596808 | 0.999929780059044 | 0.923668882802455 | ATF4/GLUL/MECP2/SHMT1/GLUD1/MTHFR/GOT1/MTH[illegible] | 9 | FALSE | FALSE |
| robust_down | BP | GO:0035082 | axoneme assembly | 1/1829 | 33/10880 | 0.997719843036377 | 0.999929780059044 | 0.923668882802455 | TTLL5 | 1 | FALSE | FALSE |
| robust_down | BP | GO:0045333 | cellular respiration | 29/1829 | 269/10880 | 0.998145512684408 | 0.999929780059044 | 0.923668882802455 | NUPR1/AIFM2/EP300/ENO1/MT-ND1/SLC25A13/NFATC | 29 | FALSE | FALSE |
| robust_down | BP | GO:0031111 | negative regulation of microtubule polymerization or de | 1/1829 | 35/10880 | 0.998423994224115 | 0.999929780059044 | 0.923668882802455 | TUBB4A | 1 | FALSE | FALSE |
| robust_down | BP | GO:0006119 | oxidative phosphorylation | 9/1829 | 115/10880 | 0.998459859406669 | 0.999929780059044 | 0.923668882802455 | NUPR1/MT-ND1/TMEM135/C2orf69/MT-ND2/SLC25A3 | 9 | FALSE | FALSE |
| robust_down | BP | GO:0019884 | antigen processing and presentation of exogenous antig | 1/1829 | 36/10880 | 0.998689786253999 | 0.999929780059044 | 0.923668882802455 | MPEG1 | 1 | FALSE | FALSE |
| robust_down | BP | GO:0022904 | respiratory electron transport chain | 7/1829 | 103/10880 | 0.999238695645605 | 0.999929780059044 | 0.923668882802455 | AIFM2/MT-ND1/MT-ND2/PLEC/VPS54/MT-ND6/COX6A1 | 7 | FALSE | FALSE |
| robust_down | BP | GO:0045132 | meiotic chromosome segregation | 1/1829 | 40/10880 | 0.999374253720145 | 0.999929780059044 | 0.923668882802455 | BAG6 | 1 | FALSE | FALSE |

| set | ONTOLOGY | ID | Description | GeneRatio | BgRatio | pvalue | p.adjust | qvalue | geneID | Count | contains_NPPA | contains_NPPB |
|---|---|---|---|---|---|---|---|---|---|---|---|---|
| robust_down | BP | GO:0042311 | vasodilation | 1/1829 | 41/10880 | 0.999479833973453 | 0.999929780059044 | 0.923668882802455 | KCNJ8 | 1 | FALSE | FALSE |
| robust_down | BP | GO:0022900 | electron transport chain | 7/1829 | 110/10880 | 0.999695889052536 | 0.999929780059044 | 0.923668882802455 | AIFM2/MT-ND1/MT-ND2/PLEC/VPS54/MT-ND6/COX6A1 | 7 | FALSE | FALSE |
| robust_down | BP | GO:0019646 | aerobic electron transport chain | 4/1829 | 84/10880 | 0.99982458678053 | 0.999929780059044 | 0.923668882802455 | MT-ND1/MT-ND2/MT-ND6/COX6A1 | 4 | FALSE | FALSE |
| robust_down | BP | GO:0006457 | protein folding | 15/1829 | 188/10880 | 0.999876091989177 | 0.999929780059044 | 0.923668882802455 | ALG12/BAG1/PDCD5/MPDU1/CHCHD4/ERO1B/ZPR1/TC[illegible] | 15 | FALSE | FALSE |
| robust_down | BP | GO:0009060 | aerobic respiration | 21/1829 | 238/10880 | 0.999884410862618 | 0.999929780059044 | 0.923668882802455 | NUPR1/EP300/ENO1/MT-ND1/TMEM135/C2orf69/MT-N | 21 | FALSE | FALSE |
| robust_down | BP | GO:0042773 | ATP synthesis coupled electron transport | 4/1829 | 90/10880 | 0.999929780059044 | 0.999929780059044 | 0.923668882802455 | MT-ND1/MT-ND2/MT-ND6/COX6A1 | 4 | FALSE | FALSE |
| robust_down | BP | GO:0042775 | mitochondrial ATP synthesis coupled electron transport | 4/1829 | 90/10880 | 0.999929780059044 | 0.999929780059044 | 0.923668882802455 | MT-ND1/MT-ND2/MT-ND6/COX6A1 | 4 | FALSE | FALSE |
| robust_down | CC | GO:0005925 | focal adhesion | 101/1877 | 391/11342 | 1.39196062544679E-06 | 0.0008811110759078 | 0.000841037262112 | GSN/TNS2/TLE2/PROCR/EGFR/RPS2/CYFIP1/LIMS2/CO | 101 | FALSE | FALSE |
| robust_down | CC | GO:0030055 | cell-substrate junction | 101/1877 | 399/11342 | 3.69489983830535E-06 | 0.0011694357988236 | 0.0011162486879933 | GSN/TNS2/TLE2/PROCR/EGFR/RPS2/CYFIP1/LIMS2/CO | 101 | FALSE | FALSE |
| robust_down | CC | GO:0005640 | nuclear outer membrane | 12/1877 | 25/11342 | 0.0002538617972534 | 0.0535648392204771 | 0.0511286567099923 | SMPD4/SYNE3/SYNE1/ENO1/CLMN/DHCR7/SLC22A3/SI | 12 | FALSE | FALSE |
| robust_down | CC | GO:0031968 | organelle outer membrane | 54/1877 | 217/11342 | 0.0009981856876605 | 0.0879414330794877 | 0.0839417686665435 | SMPD4/SYNE3/AIFM2/SYNE1/MTCH1/COASY/ACACB/FU | 54 | FALSE | FALSE |
| robust_down | CC | GO:0005766 | primary lysosome | 32/1877 | 113/11342 | 0.0011305558863935 | 0.0879414330794877 | 0.0839417686665435 | TOM1/C3/MGST1/GLA/VAT1/ANXA2/PRKCD/DPP7/IST1 | 32 | FALSE | FALSE |
| robust_down | CC | GO:0042582 | azurophil granule | 32/1877 | 113/11342 | 0.0011305558863935 | 0.0879414330794877 | 0.0839417686665435 | TOM1/C3/MGST1/GLA/VAT1/ANXA2/PRKCD/DPP7/IST1 | 32 | FALSE | FALSE |
| robust_down | CC | GO:0009925 | basal plasma membrane | 47/1877 | 184/11342 | 0.0011484212473934 | 0.0879414330794877 | 0.0839417686665435 | PTH1R/WASF2/PALM/EGFR/SLC5A6/TEK/TGFBR3/SLC1A | 47 | FALSE | FALSE |
| robust_down | CC | GO:0106139 | symbiont cell surface | 7/1877 | 12/11342 | 0.0012289091940565 | 0.0879414330794877 | 0.0839417686665435 | C3/C1R/C1S/CFH/C4A/FCN3/C4B | 7 | FALSE | FALSE |
| robust_down | CC | GO:0019867 | outer membrane | 54/1877 | 219/11342 | 0.0012503521290922 | 0.0879414330794877 | 0.0839417686665435 | SMPD4/SYNE3/AIFM2/SYNE1/MTCH1/COASY/ACACB/FU | 54 | FALSE | FALSE |
| robust_down | CC | GO:0042470 | melanosome | 28/1877 | 97/11342 | 0.0016364929053872 | 0.0941727281009195 | 0.0898896581523702 | MYO7A/ATP6V0A1/SERPINF1/SLC1A5/ANKRD27/SEC2 | 28 | FALSE | FALSE |
| robust_down | CC | GO:0048770 | pigment granule | 28/1877 | 97/11342 | 0.0016364929053872 | 0.0941727281009195 | 0.0898896581523702 | MYO7A/ATP6V0A1/SERPINF1/SLC1A5/ANKRD27/SEC2 | 28 | FALSE | FALSE |
| robust_down | CC | GO:0044217 | other organism part | 10/1877 | 23/11342 | 0.0021405909172747 | 0.103577413097765 | 0.0988666086607085 | NMT2/C3/C1R/C1S/C7/CFH/NUP153/C4A/FCN3/C4B | 10 | FALSE | FALSE |
| robust_down | CC | GO:0072562 | blood microparticle | 19/1877 | 59/11342 | 0.0022696699145727 | 0.103577413097765 | 0.0988666086607085 | GSN/SERPING1/C3/C1R/C1S/CFH/YWHAZ/PSMC5/ENG/[illegible] | 19 | FALSE | FALSE |
| robust_down | CC | GO:0010008 | endosome membrane | 100/1877 | 463/11342 | 0.0022908116640895 | 0.103577413097765 | 0.0988666086607085 | SNX30/EGFR/SLC9A7/TOM1/ATP6V0A1/APOB/MCOLN1/ | 100 | FALSE | FALSE |
| robust_down | CC | GO:0016323 | basolateral plasma membrane | 41/1877 | 162/11342 | 0.0027518160297578 | 0.11612663645578 | 0.110845080777613 | PTH1R/WASF2/PALM/EGFR/SLC5A6/TEK/TGFBR3/ANXA | 41 | FALSE | FALSE |
| robust_down | CC | GO:0043235 | receptor complex | 53/1877 | 223/11342 | 0.0032267891761786 | 0.127659846782568 | 0.121853749153062 | IRS1/PTH1R/GFRA1/GPRC5A/MUSK/EGFR/EPS8/AXL/PL | 53 | FALSE | FALSE |
| robust_down | CC | GO:0045178 | basal part of cell | 48/1877 | 199/11342 | 0.0036137027055064 | 0.134557283093271 | 0.128437483155462 | PTH1R/WASF2/PALM/EGFR/SLC5A6/TEK/TGFBR3/SLC1A | 48 | FALSE | FALSE |
| robust_down | CC | GO:0098552 | side of membrane | 85/1877 | 392/11342 | 0.0042053011222579 | 0.147886422799404 | 0.141160400244214 | ADGRA3/ALG12/GAS1/GFRA1/NEGR1/PALM/CD109/TH[illegible] | 85 | FALSE | FALSE |
| robust_down | CC | GO:0098857 | membrane microdomain | 49/1877 | 208/11342 | 0.005398046375076 | 0.159728415301894 | 0.152463807072898 | IRS1/EGFR/PTCH1/ICAM1/TEK/PLLP/RGMB/TNFRSF1B | 49 | FALSE | FALSE |
| robust_down | CC | GO:0045335 | phagocytic vesicle | 31/1877 | 119/11342 | 0.0054280686564294 | 0.159728415301894 | 0.152463807072898 | GSN/CDC42EP2/ATP6V0A1/MCOLN1/ANXA3/RAB22A/S[illegible] | 31 | FALSE | FALSE |
| robust_down | CC | GO:0005811 | lipid droplet | 24/1877 | 86/11342 | 0.0054479839273854 | 0.159728415301894 | 0.152463807072898 | AIFM2/LSS/AUP1/APOB/ZW10/EDA/TMEM135/PLIN2/A | 24 | FALSE | FALSE |
| robust_down | CC | GO:0044233 | mitochondria-associated endoplasmic reticulum membr[illegible] | 9/1877 | 22/11342 | 0.0057957217764792 | 0.159728415301894 | 0.152463807072898 | SERAC1/TOMM40/RAB32/TMX1/VPS13A/CLCC1/ATAD3[illegible] | 9 | FALSE | FALSE |
| robust_down | CC | GO:0033116 | endoplasmic reticulum-Golgi intermediate compartme | 19/1877 | 64/11342 | 0.0062102814025745 | 0.159728415301894 | 0.152463807072898 | MGAT1/STX5/MCFD2/AREG/SEC22B/CD55/PLPP3/CLN8/ | 19 | FALSE | FALSE |
| robust_down | CC | GO:0035578 | azurophil granule lumen | 19/1877 | 64/11342 | 0.0062102814025745 | 0.159728415301894 | 0.152463807072898 | C3/GLA/VAT1/ANXA2/PRKCD/DPP7/IST1/MAN2B1/GGH | 19 | FALSE | FALSE |
| robust_down | CC | GO:0001533 | cornified envelope | 7/1877 | 15/11342 | 0.0063083892299326 | 0.159728415301894 | 0.152463807072898 | JUP/PKP4/ANXA1/ANXA2/PPL/DSG2/DSP | 7 | FALSE | FALSE |
| robust_down | CC | GO:0045121 | membrane raft | 48/1877 | 206/11342 | 0.0072564104660174 | 0.176665685576502 | 0.168630753339839 | IRS1/EGFR/PTCH1/ICAM1/TEK/PLLP/RGMB/TNFRSF1B | 48 | FALSE | FALSE |
| robust_down | CC | GO:0005667 | transcription regulator complex | 83/1877 | 391/11342 | 0.0081981202166533 | 0.192200373968207 | 0.183458908552009 | GATA2/MXI1/TLE2/KLF4/RELA/JUND/HIF3A/STAT6/KD | 83 | FALSE | FALSE |
| robust_down | CC | GO:0031253 | cell projection membrane | 52/1877 | 230/11342 | 0.0098955590480006 | 0.223710317049443 | 0.213535747877909 | PALM/SPRY2/EGFR/EPS8/PTCH1/SLC5A6/ATF4/SLC27A | 52 | FALSE | FALSE |
| robust_down | CC | GO:0072379 | ER membrane insertion complex | 6/1877 | 13/11342 | 0.0121857786785881 | 0.265986134605045 | 0.253888818929568 | UBL4A/BAG6/TMCO1/NCLN/NOMO2/SGTA | 6 | FALSE | FALSE |
| robust_down | CC | GO:0005635 | nuclear envelope | 88/1877 | 425/11342 | 0.0127964078925867 | 0.27000420653358 | 0.257724144924378 | SMPD4/SREBF1/GRK5/SYNE3/EGFR/TOR1B/SYNE1/PAR[illegible] | 88 | FALSE | FALSE |
| robust_down | CC | GO:0005769 | early endosome | 73/1877 | 345/11342 | 0.0135367848609339 | 0.270655800900068 | 0.25834610412678 | SNX30/WASF2/EGFR/TOM1/APOB/RBSN/RASGEF1B/VC[illegible] | 73 | FALSE | FALSE |
| robust_down | CC | GO:0001726 | ruffle | 38/1877 | 162/11342 | 0.014045521391147 | 0.270655800900068 | 0.25834610412678 | WASF2/SPRY2/EGFR/EPS8/CYFIP1/MYO9B/TMEM87A/A | 38 | FALSE | FALSE |
| robust_down | CC | GO:0000242 | pericentriolar material | 8/1877 | 21/11342 | 0.0148522111956083 | 0.270655800900068 | 0.25834610412678 | CDK5RAP2/RAC1/CEP152/NEDD1/TUBG1/TCP1/PCM1/T | 8 | FALSE | FALSE |
| robust_down | CC | GO:0030122 | AP-2 adaptor complex | 5/1877 | 10/11342 | 0.0149651706658805 | 0.270655800900068 | 0.25834610412678 | AP2A2/STON1/TBC1D5/EPS15/AP2A1 | 5 | FALSE | FALSE |
| robust_down | CC | GO:0030128 | clathrin coat of endocytic vesicle | 5/1877 | 10/11342 | 0.0149651706658805 | 0.270655800900068 | 0.25834610412678 | AP2A2/STON1/TBC1D5/EPS15/AP2A1 | 5 | FALSE | FALSE |
| robust_down | CC | GO:0030667 | secretory granule membrane | 48/1877 | 215/11342 | 0.016075179466771 | 0.28265523895739 | 0.269799795728847 | CD109/TOM1/ATP6V0A1/AP2A2/TSPAN14/TNFRSF1B/I[illegible] | 48 | FALSE | FALSE |
| robust_down | CC | GO:0098637 | protein complex involved in cell-matrix adhesion | 6/1877 | 14/11342 | 0.0183859091464792 | 0.31454812134382 | 0.300242157896986 | MMRN2/MMRN1/LAMB1/PLAUR/LAMC1/LAMA2 | 6 | FALSE | FALSE |
| robust_down | CC | GO:0001891 | phagocytic cup | 8/1877 | 22/11342 | 0.0200273480065392 | 0.333613454951035 | 0.318440381045803 | RACK1/MCOLN1/CDC42SE2/ANXA1/RAC1/TRIP10/TLR4/ | 8 | FALSE | FALSE |
| robust_down | CC | GO:0045177 | apical part of cell | 63/1877 | 299/11342 | 0.0224295402652823 | 0.355108338764825 | 0.338957656025625 | PTH1R/EPS8/PTCH1/MYO7A/SLC5A6/TEK/VCAM1/SLC27 | 63 | FALSE | FALSE |
| robust_down | CC | GO:0000794 | condensed nuclear chromosome | 13/1877 | 44/11342 | 0.0224397054511738 | 0.355108338764825 | 0.338957656025625 | RAD1/SYN1/SUN2/SMC3/TUBG1/NOL6/NCAPD3/BRD4/[illegible] | 13 | FALSE | FALSE |
| robust_down | CC | GO:0005903 | brush border | 16/1877 | 58/11342 | 0.0232762615573081 | 0.359362769896976 | 0.343018591370856 | EPS8/SLC5A6/SLC27A4/PLEC/ACTB/EZR/ABCB1/GNA13/ | 16 | FALSE | FALSE |
| robust_down | CC | GO:0030687 | preribosome, large subunit precursor | 6/1877 | 15/11342 | 0.0264375890908436 | 0.398452235583428 | 0.380330229026171 | NIP7/WDR74/EBNA1BP2/FTSJ3/WDR12/RRS1 | 6 | FALSE | FALSE |
| robust_down | CC | GO:0030139 | endocytic vesicle | 55/1877 | 261/11342 | 0.0311628360848656 | 0.455494607248849 | 0.43477825652422 | GSN/EGFR/CDC42EP2/PTCH1/ATP6V0A1/APOB/MCOLN[illegible] | 55 | FALSE | FALSE |
| robust_down | CC | GO:0031965 | nuclear membrane | 57/1877 | 272/11342 | 0.031661552478593 | 0.455494607248849 | 0.43477825652422 | SMPD4/GRK5/SYNE3/EGFR/TOR1B/SYNE1/POM121/AH[illegible] | 57 | FALSE | FALSE |
| robust_down | CC | GO:0070971 | endoplasmic reticulum exit site | 8/1877 | 24/11342 | 0.0339696582324661 | 0.467581752744778 | 0.446315666542783 | APOB/PREB/PLPP3/SEC24C/SEC23B/MIA3/SURF4/SEC16 | 8 | FALSE | FALSE |
| robust_down | CC | GO:0030666 | endocytic vesicle membrane | 34/1877 | 151/11342 | 0.03397908471763 | 0.467581752744778 | 0.446315666542783 | EGFR/PTCH1/ATP6V0A1/APOB/MCOLN1/AP2A2/ANXA3/ | 34 | FALSE | FALSE |
| robust_down | CC | GO:0032590 | dendrite membrane | 7/1877 | 20/11342 | 0.0357391002638967 | 0.472771444094656 | 0.451269325534767 | ATF4/DAGLA/SHISA6/HCN2/MPP2/ATP6AP2/KCNB1 | 7 | FALSE | FALSE |
| robust_down | CC | GO:0030132 | clathrin coat of coated pit | 6/1877 | 16/11342 | 0.0365201377207424 | 0.472771444094656 | 0.451269325534767 | AP2A2/STON1/TBC1D5/EPS15/AP2A1/EPS15L1 | 6 | FALSE | FALSE |
| robust_down | CC | GO:0098685 | Schaffer collateral - CA1 synapse | 18/1877 | 71/11342 | 0.0379144760014548 | 0.472771444094656 | 0.451269325534767 | PTPRS/AKAP12/BAIAP2/DVL1/SYN2/PPP3CA/SYN1/CAS | 18 | FALSE | FALSE |
| robust_down | CC | GO:0042581 | specific granule | 25/1877 | 106/11342 | 0.0382074768329932 | 0.472771444094656 | 0.451269325534767 | CYFIP1/TOM1/JUP/ANXA3/TSPAN14/TNFRSF1B/HVCN1 | 25 | FALSE | FALSE |
| robust_down | CC | GO:0043198 | dendritic shaft | 9/1877 | 29/11342 | 0.0394833847748365 | 0.472771444094656 | 0.451269325534767 | NEGR1/NLGN2/LPAR1/BAIAP2/SLC1A1/PSEN1/HCN2/M[illegible] | 9 | FALSE | FALSE |
| robust_down | CC | GO:0005741 | mitochondrial outer membrane | 42/1877 | 195/11342 | 0.0397287726235506 | 0.472771444094656 | 0.451269325534767 | AIFM2/MTCH1/COASY/ACACB/FUNDC2/ACSL1/MGST1/[illegible] | 42 | FALSE | FALSE |
| robust_down | CC | GO:0030426 | growth cone | 29/1877 | 127/11342 | 0.0402311066136146 | 0.472771444094656 | 0.451269325534767 | EPS8/PTCH1/PTPRS/SHTN1/DVL1/NEO1/DBN1/SIGMAR1 | 29 | FALSE | FALSE |
| robust_down | CC | GO:0031983 | vesicle lumen | 50/1877 | 238/11342 | 0.0403312132403024 | 0.472771444094656 | 0.451269325534767 | GSN/SERPING1/TIMP3/EGFR/CYFIP1/C3/JUP/CTSH/AD | 50 | FALSE | FALSE |
| robust_down | CC | GO:0005911 | cell-cell junction | 74/1877 | 370/11342 | 0.0429272802184207 | 0.476787928905214 | 0.455103136595316 | PMP22/WASF2/LIMS2/JUP/ADAM15/PKP4/TEK/BAIAP2 | 74 | FALSE | FALSE |

| set | ONTOLOGY | ID | Description | GeneRatio | BgRatio | pvalue | p.adjust | qvalue | geneID | Count | contains_NPPA | contains_NPPB |
|---|---|---|---|---|---|---|---|---|---|---|---|---|
| robust_down | CC | GO:0031526 | brush border membrane | 8/1877 | 25/11342 | 0.0429335101857776 | 0.476787928905214 | 0.455103136595316 | SLC5A6/SLC27A4/ABCB1/GNA13/GNA12/SLC5A1/SLC11 | 8 | FALSE | FALSE |
| robust_down | CC | GO:0099524 | postsynaptic cytosol | 8/1877 | 25/11342 | 0.0429335101857776 | 0.476787928905214 | 0.455103136595316 | BAIAP2/DBN1/GNAQ/SENP1/PLCB3/KIF5C/FBXO45/HTT | 8 | FALSE | FALSE |
| robust_down | CC | GO:0031252 | cell leading edge | 70/1877 | 350/11342 | 0.04784800147691 | 0.515532782702276 | 0.492085835654954 | GSN/WASF2/SPRY2/EGFR/EPS8/PTPN13/CYFIP1/RIPOR | 70 | FALSE | FALSE |
| robust_down | CC | GO:0055037 | recycling endosome | 37/1877 | 171/11342 | 0.04805123883007 | 0.515532782702276 | 0.492085835654954 | SLC9A7/GPR161/TBC1D12/STX8/ATP11C/ULK1/RAC1/A | 37 | FALSE | FALSE |
| robust_down | CC | GO:0000793 | condensed chromosome | 42/1877 | 199/11342 | 0.0528473272837189 | 0.547050924720105 | 0.522170501021602 | ZW10/AHCTF1/RAD1/SYN1/RIF1/KANSL1/AKAP8/PPP1 | 42 | FALSE | FALSE |
| robust_down | CC | GO:0009897 | external side of plasma membrane | 39/1877 | 183/11342 | 0.0531080408289306 | 0.547050924720105 | 0.522170501021602 | ADGRA3/GFRA1/THBD/ICAM1/VCAM1/ADA/TGFBR3/CL | 39 | FALSE | FALSE |
| robust_down | CC | GO:0060205 | cytoplasmic vesicle lumen | 49/1877 | 237/11342 | 0.053581607160579 | 0.547050924720105 | 0.522170501021602 | GSN/SERPING1/TIMP3/CYFIP1/C3/JUP/CTSH/ADA/MMR | 49 | FALSE | FALSE |
| robust_down | CC | GO:0016363 | nuclear matrix | 25/1877 | 110/11342 | 0.0564858868811954 | 0.5663851527058 | 0.540625388963381 | STAG1/MORC3/HES1/AHCTF1/STAG2/ATN1/POLA1/CA | 25 | FALSE | FALSE |
| robust_down | CC | GO:0030427 | site of polarized growth | 29/1877 | 131/11342 | 0.0572648495626717 | 0.5663851527058 | 0.540625388963381 | EPS8/PTCH1/PTPRS/SHTN1/DVL1/NEO1/DBN1/SIGMAR1 | 29 | FALSE | FALSE |
| robust_down | CC | GO:0005838 | proteasome regulatory particle | 7/1877 | 22/11342 | 0.0583883033007417 | 0.5686122459903 | 0.542751191815801 | ADRM1/PSMC5/PSMC3/PSMD7/PSMD12/PSMD4/PSMD | 7 | FALSE | FALSE |
| robust_down | CC | GO:0031901 | early endosome membrane | 33/1877 | 153/11342 | 0.0614487463882833 | 0.589349340360353 | 0.562545142374395 | SNX30/EGFR/TOM1/RBSN/DAGLA/CLEC10A/STEAP4/WD | 33 | FALSE | FALSE |
| robust_down | CC | GO:0034399 | nuclear periphery | 8/1877 | 27/11342 | 0.0652010714429909 | 0.606991656945156 | 0.579385068739535 | ATF4/NUP205/CASK/MSX1/RNF220/NUP153/EBNA1BP2 | 8 | FALSE | FALSE |
| robust_down | CC | GO:0016324 | apical plasma membrane | 46/1877 | 224/11342 | 0.0657845692408713 | 0.606991656945156 | 0.579385068739535 | PTH1R/MYO7A/SLC5A6/TEK/SLC27A4/PLLP/PDGFRB/EM | 46 | FALSE | FALSE |
| robust_down | CC | GO:0034774 | secretory granule lumen | 48/1877 | 235/11342 | 0.0661649673447326 | 0.606991656945156 | 0.579385068739535 | GSN/SERPING1/TIMP3/CYFIP1/C3/JUP/CTSH/MMRN1/G | 48 | FALSE | FALSE |
| robust_down | CC | GO:0030669 | clathrin-coated endocytic vesicle membrane | 13/1877 | 51/11342 | 0.0681046046491577 | 0.607272533441427 | 0.579653170691576 | EGFR/APOB/AP2A2/IGF2R/AREG/STON1/SLC2A8/LDLR/ | 13 | FALSE | FALSE |
| robust_down | CC | GO:0030670 | phagocytic vesicle membrane | 16/1877 | 66/11342 | 0.0690736530928638 | 0.607272533441427 | 0.579653170691576 | ATP6V0A1/MCOLN1/ANXA3/RAB22A/SEC22B/HVCN1/SY | 16 | FALSE | FALSE |
| robust_down | CC | GO:0035579 | specific granule membrane | 16/1877 | 66/11342 | 0.0690736530928638 | 0.607272533441427 | 0.579653170691576 | TOM1/TSPAN14/TNFRSF1B/HVCN1/KCNAB2/C3AR1/ST | 16 | FALSE | FALSE |
| robust_down | CC | GO:0098797 | plasma membrane protein complex | 66/1877 | 336/11342 | 0.0724044109897807 | 0.627835508993578 | 0.599280921530413 | IRS1/GFRA1/EGFR/EPS8/JUP/BIRC2/AP2A2/VCAM1/RI | 66 | FALSE | FALSE |
| robust_down | CC | GO:0044232 | organelle membrane contact site | 12/1877 | 47/11342 | 0.0768851761987168 | 0.649041360685004 | 0.61952230985814 | SERAC1/TOMM40/PIK3R4/RAB32/TMX1/ESYT2/VPS13A/ | 12 | FALSE | FALSE |
| robust_down | CC | GO:0005902 | microvillus | 14/1877 | 57/11342 | 0.0779090503968307 | 0.649041360685004 | 0.61952230985814 | CD302/MYO7A/TEK/ICAM2/VCAM1/SLC27A4/PDGFRA/T | 14 | FALSE | FALSE |
| robust_down | CC | GO:0030684 | preribosome | 22/1877 | 98/11342 | 0.0784606290854522 | 0.649041360685004 | 0.61952230985814 | RPS5/DHX37/TBL3/NIP7/WDR74/UTP18/RRP1/RPS6/RP | 22 | FALSE | FALSE |
| robust_down | CC | GO:0030904 | retromer complex | 6/1877 | 19/11342 | 0.0799766605583418 | 0.649041360685004 | 0.61952230985814 | DENND4C/TBC1D5/ANKFY1/VPS26B/SNX8/VPS26A | 6 | FALSE | FALSE |
| robust_down | CC | GO:0042575 | DNA polymerase complex | 6/1877 | 19/11342 | 0.0799766605583418 | 0.649041360685004 | 0.61952230985814 | POLE/POLA1/CHRAC1/PRIM2/MAD2L2/POLG | 6 | FALSE | FALSE |
| robust_down | CC | GO:0016328 | lateral plasma membrane | 11/1877 | 43/11342 | 0.0869603659393565 | 0.696783691640667 | 0.665093271808003 | GPSM2/DVL1/ANXA1/MARK2/DSG2/GNA12/CORO1C/AT | 11 | FALSE | FALSE |
| robust_down | CC | GO:0031209 | SCAR complex | 4/1877 | 11/11342 | 0.0934750786689288 | 0.722284445444802 | 0.689434225800809 | WASF2/CYFIP1/CYFIP2/NCKAP1L | 4 | FALSE | FALSE |
| robust_down | CC | GO:0043083 | synaptic cleft | 4/1877 | 11/11342 | 0.0934750786689288 | 0.722284445444802 | 0.689434225800809 | LAMA5/SLC1A1/CBLN1/LAMA2 | 4 | FALSE | FALSE |
| robust_down | CC | GO:0030425 | dendrite | 79/1877 | 415/11342 | 0.0947071231783864 | 0.722284445444802 | 0.689434225800809 | CLSTN2/NEGR1/PALM/ZNF385A/RACK1/PTCH1/NLGN2/ | 79 | FALSE | FALSE |
| robust_down | CC | GO:0097447 | dendritic tree | 79/1877 | 415/11342 | 0.0947071231783864 | 0.722284445444802 | 0.689434225800809 | CLSTN2/NEGR1/PALM/ZNF385A/RACK1/PTCH1/NLGN2/ | 79 | FALSE | FALSE |
| robust_down | CC | GO:0032589 | neuron projection membrane | 9/1877 | 34/11342 | 0.0967229953711225 | 0.723408194152895 | 0.690506865292694 | ATF4/DAGLA/EPB41L3/SHISA6/HCN2/MPP2/SPTBN1/AT | 9 | FALSE | FALSE |
| robust_down | CC | GO:0002102 | podosome | 10/1877 | 39/11342 | 0.0985716460848454 | 0.723408194152895 | 0.690506865292694 | GSN/VCAM1/RHOU/PTPN12/PLEC/DBNL/HNRNPK/CD2A | 10 | FALSE | FALSE |
| robust_down | CC | GO:0090575 | RNA polymerase II transcription regulator complex | 42/1877 | 209/11342 | 0.099101627780242 | 0.723408194152895 | 0.690506865292694 | MXI1/JUND/STAT6/RXRA/ATF4/TAF11/MED8/PBX1/TL | 42 | FALSE | FALSE |
| robust_down | CC | GO:0035577 | azurophil granule membrane | 11/1877 | 44/11342 | 0.0994257707603505 | 0.723408194152895 | 0.690506865292694 | TOM1/MGST1/PSEN1/RAP1B/C3AR1/CD63/SURF4/CPN | 11 | FALSE | FALSE |
| robust_down | CC | GO:0005775 | vacuolar lumen | 27/1877 | 128/11342 | 0.104089590738582 | 0.735365030018937 | 0.701919892293789 | DCN/PRELP/APOB/C3/PDGFRB/GLA/VAT1/ANXA2/PRKC | 27 | FALSE | FALSE |
| robust_down | CC | GO:0022624 | proteasome accessory complex | 7/1877 | 25/11342 | 0.105834931200994 | 0.735365030018937 | 0.701919892293789 | ADRM1/PSMC5/PSMC3/PSMD7/PSMD12/PSMD4/PSMD | 7 | FALSE | FALSE |
| robust_down | CC | GO:0005938 | cell cortex | 47/1877 | 238/11342 | 0.106638248002913 | 0.735365030018937 | 0.701919892293789 | GSN/CD302/GPSM2/EPS8/MYO7A/AKAP12/MYO9B/ML[illegible] | 47 | FALSE | FALSE |
| robust_down | CC | GO:0055038 | recycling endosome membrane | 20/1877 | 91/11342 | 0.106877697885849 | 0.735365030018937 | 0.701919892293789 | SLC9A7/ATP11C/RAC1/SLC1A1/EHD2/RAB8B/RAB8A/RA | 20 | FALSE | FALSE |
| robust_down | CC | GO:0098862 | cluster of actin-based cell projections | 20/1877 | 91/11342 | 0.106877697885849 | 0.735365030018937 | 0.701919892293789 | EPS8/MYO7A/SLC5A6/SLC27A4/SLC4A7/RAC1/PLEC/ACT | 20 | FALSE | FALSE |
| robust_down | CC | GO:0045334 | clathrin-coated endocytic vesicle | 14/1877 | 60/11342 | 0.109713092106537 | 0.746756852725138 | 0.712793603499175 | EGFR/APOB/AP2A2/IGF2R/AREG/STON1/SLC2A8/LDLR/ | 14 | FALSE | FALSE |
| robust_down | CC | GO:0101003 | ficolin-1-rich granule membrane | 10/1877 | 40/11342 | 0.112904382241003 | 0.753703084766754 | 0.719423913953798 | ATP6V0A1/AP2A2/RAC1/CD55/ARL8A/ATP6AP2/DSP/N[illegible] | 10 | FALSE | FALSE |
| robust_down | CC | GO:0009898 | cytoplasmic side of plasma membrane | 24/1877 | 113/11342 | 0.11311499692392 | 0.753703084766754 | 0.719423913953798 | PALM/JUP/BIRC2/AP2A2/PKP4/PPP3CA/GNAQ/GNB2/G | 24 | FALSE | FALSE |
| robust_down | CC | GO:0070820 | tertiary granule | 23/1877 | 108/11342 | 0.116290421207046 | 0.754333345980676 | 0.720025510256769 | CYFIP1/ATP6V0A1/CTSH/AP2A2/TSPAN14/CST3/RAC1/ | 23 | FALSE | FALSE |
| robust_down | CC | GO:0098858 | actin-based cell projection | 30/1877 | 146/11342 | 0.117412899373666 | 0.754333345980676 | 0.720025510256769 | CD302/PALM/EPS8/MYO7A/TEK/ICAM2/VCAM1/SLC27A | 30 | FALSE | FALSE |
| robust_down | CC | GO:0005912 | adherens junction | 32/1877 | 157/11342 | 0.117976305295556 | 0.754333345980676 | 0.720025510256769 | JUP/ADAM15/PKP4/BAIAP2/TNKS1BP1/WNK3/CDH19/A | 32 | FALSE | FALSE |
| robust_down | CC | GO:0098562 | cytoplasmic side of membrane | 32/1877 | 157/11342 | 0.117976305295556 | 0.754333345980676 | 0.720025510256769 | PALM/JUP/BIRC2/AP2A2/PKP4/PPP3CA/ALG5/GNAQ/H | 32 | FALSE | FALSE |
| robust_down | CC | GO:0001931 | uropod | 4/1877 | 12/11342 | 0.12257448243288 | 0.76786064697693 | 0.73293757606179 | ICAM2/FLOT2/EZR/PIP5K1B | 4 | FALSE | FALSE |
| robust_down | CC | GO:0032281 | AMPA glutamate receptor complex | 4/1877 | 12/11342 | 0.12257448243288 | 0.76786064697693 | 0.73293757606179 | PORCN/DLG3/SHISA6/ABHD12 | 4 | FALSE | FALSE |
| robust_down | CC | GO:0031256 | leading edge membrane | 28/1877 | 136/11342 | 0.124601047098556 | 0.76786064697693 | 0.73293757606179 | SPRY2/EGFR/EPS8/ATF4/AIF1L/DAGLA/RAC1/EPHA2/S | 28 | FALSE | FALSE |
| robust_down | CC | GO:0042383 | sarcolemma | 23/1877 | 109/11342 | 0.125432077276057 | 0.76786064697693 | 0.73293757606179 | SMPD4/VCAM1/PPP3CA/ANXA1/KCNJ11/AHNAK/ANXA2 | 23 | FALSE | FALSE |
| robust_down | CC | GO:0060170 | ciliary membrane | 11/1877 | 46/11342 | 0.127348239373467 | 0.76786064697693 | 0.73293757606179 | PTCH1/GPR161/EVC2/CASK/BBS7/BBIP1/PKD2/RAB8A/E | 11 | FALSE | FALSE |
| robust_down | CC | GO:0001750 | photoreceptor outer segment | 10/1877 | 41/11342 | 0.128343198737466 | 0.76786064697693 | 0.73293757606179 | WDR19/MYO7A/CEP250/GNAQ/BBS7/RGS9BP/GNA11/S | 10 | FALSE | FALSE |
| robust_down | CC | GO:0099522 | cytosolic region | 9/1877 | 36/11342 | 0.128583299493767 | 0.76786064697693 | 0.73293757606179 | BAIAP2/DBN1/GNAQ/SENP1/GDI1/PLCB3/KIF5C/FBXO45 | 9 | FALSE | FALSE |
| robust_down | CC | GO:0000792 | heterochromatin | 15/1877 | 67/11342 | 0.131643999740337 | 0.778791138650778 | 0.743370938032006 | PHC2/TNKS1BP1/SNAI1/SIRT1/CHRAC1/MECP2/TCP1/ | 15 | FALSE | FALSE |
| robust_down | CC | GO:0034702 | monoatomic ion channel complex | 30/1877 | 148/11342 | 0.13340479080908 | 0.781900301686553 | 0.74633869322039 | EPS8/CLCN7/KCNIP2/CACNA1H/SCN3A/KCNJ11/AKAP9/ | 30 | FALSE | FALSE |
| robust_down | CC | GO:0005666 | RNA polymerase III complex | 5/1877 | 17/11342 | 0.136354099229292 | 0.791854539560931 | 0.755840202391244 | POLR3C/POLR3B/POLR3H/POLR1C/POLR1D | 5 | FALSE | FALSE |
| robust_down | CC | GO:0005834 | heterotrimeric G-protein complex | 6/1877 | 22/11342 | 0.143155045441024 | 0.816370664542057 | 0.779241309465604 | GNAQ/GNB2/GNA11/GNA13/GNA12/GNAI3 | 6 | FALSE | FALSE |
| robust_down | CC | GO:0098554 | cytoplasmic side of endoplasmic reticulum membrane | 6/1877 | 22/11342 | 0.143155045441024 | 0.816370664542057 | 0.779241309465604 | ALG5/HM13/PKD2/EPM2A/THADA/DNAJA1 | 6 | FALSE | FALSE |
| robust_down | CC | GO:0071013 | catalytic step 2 spliceosome | 18/1877 | 84/11342 | 0.14490689042583 | 0.818982693210273 | 0.781734540455137 | PRPF8/HNRNPA2B1/SNRNP200/SART1/SF3B2/SF3B1/ | 18 | FALSE | FALSE |
| robust_down | CC | GO:0015629 | actin cytoskeleton | 77/1877 | 415/11342 | 0.146531885618028 | 0.82083790793108 | 0.783505378153222 | GSN/ARHGAP21/WASF2/SPRY2/AXL/MYO7A/CORO2B/T | 77 | FALSE | FALSE |
| robust_down | CC | GO:0030136 | clathrin-coated vesicle | 32/1877 | 161/11342 | 0.15000722234896 | 0.832934839885016 | 0.795052129531885 | EGFR/ATP6V0A1/APOB/AP2A2/SH3BP4/DENND1A/HEAT | 32 | FALSE | FALSE |
| robust_down | CC | GO:0031254 | cell trailing edge | 4/1877 | 13/11342 | 0.154959661767471 | 0.845598843955251 | 0.807140162019313 | ICAM2/FLOT2/EZR/PIP5K1B | 4 | FALSE | FALSE |
| robust_down | CC | GO:0031616 | spindle pole centrosome | 4/1877 | 13/11342 | 0.154959661767471 | 0.845598843955251 | 0.807140162019313 | TMEM201/NPM1/CEP250/TBCCD1 | 4 | FALSE | FALSE |
| robust_down | CC | GO:0150034 | distal axon | 35/1877 | 179/11342 | 0.161107064803874 | 0.863861137824994 | 0.824571868481827 | EPS8/PTCH1/PTPRS/UNC13B/SHTN1/DVL1/NEO1/DBN1/ | 35 | FALSE | FALSE |

| set | ONTOLOGY | ID | Description | GeneRatio | BgRatio | pvalue | p.adjust | qvalue | geneID | Count | contains_NPPA | contains_NPPB |
|---|---|---|---|---|---|---|---|---|---|---|---|---|
| robust_down | CC | GO:0009295 | nucleoid | 10/1877 | 43/11342 | 0.162400435072945 | 0.863861137824994 | 0.824571868481827 | ACADVL/HADHA/HADHB/TWNK/HSPA9/DHX30/ATAD3A | 10 | FALSE | FALSE |
| robust_down | CC | GO:0042645 | mitochondrial nucleoid | 10/1877 | 43/11342 | 0.162400435072945 | 0.863861137824994 | 0.824571868481827 | ACADVL/HADHA/HADHB/TWNK/HSPA9/DHX30/ATAD3A | 10 | FALSE | FALSE |
| robust_down | CC | GO:0098802 | plasma membrane signaling receptor complex | 21/1877 | 102/11342 | 0.165590106399106 | 0.86923959134886 | 0.82970570455516 | IRS1/EPS8/BIRC2/BMP2/ITGB4/TGFBR2/ACVRL1/PORCN | 21 | FALSE | FALSE |
| robust_down | CC | GO:0097431 | mitotic spindle pole | 8/1877 | 33/11342 | 0.167519402567921 | 0.86923959134886 | 0.82970570455516 | GPSM2/STAG1/STAG2/CDK5RAP2/SMC3/IK/KATNA1/GIT | 8 | FALSE | FALSE |
| robust_down | CC | GO:1905360 | GTPase complex | 7/1877 | 28/11342 | 0.168702277701375 | 0.86923959134886 | 0.82970570455516 | GNAQ/GNB2/GNA11/SOS1/GNA13/GNA12/GNAI3 | 7 | FALSE | FALSE |
| robust_down | CC | GO:0097730 | non-motile cilium | 18/1877 | 86/11342 | 0.169534061706529 | 0.86923959134886 | 0.82970570455516 | WDR19/C1orf115/MYO7A/CEP250/TOPORS/RAC1/GNA[illegible] | 18 | FALSE | FALSE |
| robust_down | CC | GO:0001650 | fibrillar center | 28/1877 | 141/11342 | 0.170277581875606 | 0.86923959134886 | 0.82970570455516 | MALT1/IP6K1/STAG2/KLF6/SNAI1/FBLIM1/ARHGAP32/ | 28 | FALSE | FALSE |
| robust_down | CC | GO:0017053 | transcription repressor complex | 14/1877 | 65/11342 | 0.177411545219382 | 0.898412064990949 | 0.857551384892001 | JUND/SKI/CTNNBIP1/SP1/RBBP8/PRDM10/CTBP2/NCOR | 14 | FALSE | FALSE |
| robust_down | CC | GO:0002080 | acrosomal membrane | 4/1877 | 14/11342 | 0.190099968283868 | 0.905114615727247 | 0.863949096911017 | SERPINA5/FLOT2/PLA1A/VPS13B | 4 | FALSE | FALSE |
| robust_down | CC | GO:0031010 | ISWI-type complex | 4/1877 | 14/11342 | 0.190099968283868 | 0.905114615727247 | 0.863949096911017 | CECR2/CHRAC1/BAZ1B/BAZ2A | 4 | FALSE | FALSE |
| robust_down | CC | GO:0042827 | platelet dense granule | 4/1877 | 14/11342 | 0.190099968283868 | 0.905114615727247 | 0.863949096911017 | TIMP3/CD63/FAM3C/ABCC4 | 4 | FALSE | FALSE |
| robust_down | CC | GO:0097440 | apical dendrite | 4/1877 | 14/11342 | 0.190099968283868 | 0.905114615727247 | 0.863949096911017 | NEGR1/SLC1A1/GSK3A/FLNA | 4 | FALSE | FALSE |
| robust_down | CC | GO:1905370 | serine-type endopeptidase complex | 4/1877 | 14/11342 | 0.190099968283868 | 0.905114615727247 | 0.863949096911017 | THBD/CFH/FCN3/PLAUR | 4 | FALSE | FALSE |
| robust_down | CC | GO:0031012 | extracellular matrix | 56/1877 | 302/11342 | 0.191901452513147 | 0.905114615727247 | 0.863949096911017 | DCN/PRELP/SERPING1/TIMP3/MMP2/ADAMTS5/FBLN5/ | 56 | FALSE | FALSE |
| robust_down | CC | GO:0098686 | hippocampal mossy fiber to CA3 synapse | 7/1877 | 29/11342 | 0.192637247177707 | 0.905114615727247 | 0.863949096911017 | LNX1/SYT7/ADCY1/STXBP5/YWHAZ/NECTIN1/NECTIN3 | 7 | FALSE | FALSE |
| robust_down | CC | GO:0005682 | U5 snRNP | 5/1877 | 19/11342 | 0.194652002869239 | 0.905114615727247 | 0.863949096911017 | PRPF8/SNRNP200/DDX23/TSSC4/AAR2 | 5 | FALSE | FALSE |
| robust_down | CC | GO:0008328 | ionotropic glutamate receptor complex | 5/1877 | 19/11342 | 0.194652002869239 | 0.905114615727247 | 0.863949096911017 | EPS8/PORCN/DLG3/SHISA6/ABHD12 | 5 | FALSE | FALSE |
| robust_down | CC | GO:1990391 | DNA repair complex | 5/1877 | 19/11342 | 0.194652002869239 | 0.905114615727247 | 0.863949096911017 | KDM1A/PALB2/XRCC5/LIG4/TP53BP1 | 5 | FALSE | FALSE |
| robust_down | CC | GO:0005793 | endoplasmic reticulum-Golgi intermediate compartment | 22/1877 | 110/11342 | 0.19542736415854 | 0.905114615727247 | 0.863949096911017 | MGAT1/MAN1A1/STX5/RGMB/MCFD2/AREG/SEC22B/C[illegible] | 22 | FALSE | FALSE |
| robust_down | CC | GO:0030312 | external encapsulating structure | 56/1877 | 303/11342 | 0.199247946203136 | 0.905114615727247 | 0.863949096911017 | DCN/PRELP/SERPING1/TIMP3/MMP2/ADAMTS5/FBLN5/ | 56 | FALSE | FALSE |
| robust_down | CC | GO:0000775 | chromosome, centromeric region | 36/1877 | 189/11342 | 0.20042266863885 | 0.905114615727247 | 0.863949096911017 | STAG1/ZW10/AHCTF1/STAG2/SNAI1/PPP2R5A/ERCC6L | 36 | FALSE | FALSE |
| robust_down | CC | GO:0005604 | basement membrane | 17/1877 | 83/11342 | 0.203086153418525 | 0.905114615727247 | 0.863949096911017 | TIMP3/LAMA5/COL4A4/SERPINF1/MMRN2/CASK/ITGB | 17 | FALSE | FALSE |
| robust_down | CC | GO:0031201 | SNARE complex | 9/1877 | 40/11342 | 0.20631418097924 | 0.905114615727247 | 0.863949096911017 | STX5/DOC2B/NAPA/STX8/SYN2/STXBP5/STX3/VAMP8/S | 9 | FALSE | FALSE |
| robust_down | CC | GO:0098687 | chromosomal region | 56/1877 | 304/11342 | 0.206743056496407 | 0.905114615727247 | 0.863949096911017 | STAG1/KDM1A/WRN/ZW10/AHCTF1/STAG2/SNAI1/PPP2 | 56 | FALSE | FALSE |
| robust_down | CC | GO:0030175 | filopodium | 16/1877 | 78/11342 | 0.210326926815828 | 0.905114615727247 | 0.863949096911017 | CD302/PALM/VCAM1/BAIAP2/SHTN1/FMR1/EZR/RAPH | 16 | FALSE | FALSE |
| robust_down | CC | GO:0097733 | photoreceptor cell cilium | 13/1877 | 62/11342 | 0.216701675467692 | 0.905114615727247 | 0.863949096911017 | WDR19/MYO7A/CEP250/TOPORS/GNAQ/BBS7/IFT122/[illegible] | 13 | FALSE | FALSE |
| robust_down | CC | GO:0000346 | transcription export complex | 3/1877 | 10/11342 | 0.221436791698649 | 0.905114615727247 | 0.863949096911017 | THOC6/THOC5/THOC2 | 3 | FALSE | FALSE |
| robust_down | CC | GO:0000813 | ESCRT I complex | 3/1877 | 10/11342 | 0.221436791698649 | 0.905114615727247 | 0.863949096911017 | VPS37C/UEVLD/UBAP1 | 3 | FALSE | FALSE |
| robust_down | CC | GO:0031080 | nuclear pore outer ring | 3/1877 | 10/11342 | 0.221436791698649 | 0.905114615727247 | 0.863949096911017 | AHCTF1/NUP160/SEH1L | 3 | FALSE | FALSE |
| robust_down | CC | GO:0032591 | dendritic spine membrane | 3/1877 | 10/11342 | 0.221436791698649 | 0.905114615727247 | 0.863949096911017 | DAGLA/SHISA6/ATP6AP2 | 3 | FALSE | FALSE |
| robust_down | CC | GO:0042382 | paraspeckles | 3/1877 | 10/11342 | 0.221436791698649 | 0.905114615727247 | 0.863949096911017 | NONO/BCL6/HNRNPM | 3 | FALSE | FALSE |
| robust_down | CC | GO:0043218 | compact myelin | 3/1877 | 10/11342 | 0.221436791698649 | 0.905114615727247 | 0.863949096911017 | PMP22/PLLP/ANXA2 | 3 | FALSE | FALSE |
| robust_down | CC | GO:0098837 | postsynaptic recycling endosome | 3/1877 | 10/11342 | 0.221436791698649 | 0.905114615727247 | 0.863949096911017 | RAB11A/VPS26B/ZDHHC2 | 3 | FALSE | FALSE |
| robust_down | CC | GO:1990531 | phospholipid-translocating ATPase complex | 3/1877 | 10/11342 | 0.221436791698649 | 0.905114615727247 | 0.863949096911017 | ATP11C/ATP10A/ATP8B2 | 3 | FALSE | FALSE |
| robust_down | CC | GO:0005884 | actin filament | 18/1877 | 90/11342 | 0.224742947103598 | 0.905114615727247 | 0.863949096911017 | TEK/MYO9B/KEAP1/AIF1L/ARHGAP6/ANXA1/RAC1/MA | 18 | FALSE | FALSE |
| robust_down | CC | GO:0005765 | lysosomal membrane | 67/1877 | 370/11342 | 0.224873041546379 | 0.905114615727247 | 0.863949096911017 | VASN/CLCN7/TOM1/MYO7A/ATP6V0A1/MCOLN1/AP2A | 67 | FALSE | FALSE |
| robust_down | CC | GO:0098852 | lytic vacuole membrane | 67/1877 | 370/11342 | 0.224873041546379 | 0.905114615727247 | 0.863949096911017 | VASN/CLCN7/TOM1/MYO7A/ATP6V0A1/MCOLN1/AP2A | 67 | FALSE | FALSE |
| robust_down | CC | GO:0098878 | neurotransmitter receptor complex | 5/1877 | 20/11342 | 0.226557465502237 | 0.905114615727247 | 0.863949096911017 | EPS8/PORCN/DLG3/SHISA6/ABHD12 | 5 | FALSE | FALSE |
| robust_down | CC | GO:0016581 | NuRD complex | 4/1877 | 15/11342 | 0.227429211780075 | 0.905114615727247 | 0.863949096911017 | MTA2/CDK2AP2/MBD2/MBD3 | 4 | FALSE | FALSE |
| robust_down | CC | GO:0031092 | platelet alpha granule membrane | 4/1877 | 15/11342 | 0.227429211780075 | 0.905114615727247 | 0.863949096911017 | CD109/SYTL4/CD9/CD36 | 4 | FALSE | FALSE |
| robust_down | CC | GO:0090545 | CHD-type complex | 4/1877 | 15/11342 | 0.227429211780075 | 0.905114615727247 | 0.863949096911017 | MTA2/CDK2AP2/MBD2/MBD3 | 4 | FALSE | FALSE |
| robust_down | CC | GO:1905286 | serine-type peptidase complex | 4/1877 | 15/11342 | 0.227429211780075 | 0.905114615727247 | 0.863949096911017 | THBD/CFH/FCN3/PLAUR | 4 | FALSE | FALSE |
| robust_down | CC | GO:0030424 | axon | 77/1877 | 429/11342 | 0.231041168577087 | 0.905114615727247 | 0.863949096911017 | GFRA1/PALM/EPS8/PTCH1/NLGN2/SSNA1/PTPRS/DAGLA | 77 | FALSE | FALSE |
| robust_down | CC | GO:0005774 | vacuolar membrane | 72/1877 | 400/11342 | 0.231720272901154 | 0.905114615727247 | 0.863949096911017 | VASN/CLCN7/TOM1/MYO7A/ATP6V0A1/THBD/MCOLN1 | 72 | FALSE | FALSE |
| robust_down | CC | GO:0005791 | rough endoplasmic reticulum | 11/1877 | 52/11342 | 0.23290197654356 | 0.905114615727247 | 0.863949096911017 | SYNE3/SEC63/ALG5/ZC3H12A/HM13/RPL4/PSEN1/SRPR | 11 | FALSE | FALSE |
| robust_down | CC | GO:0032587 | ruffle membrane | 17/1877 | 85/11342 | 0.23307058825204 | 0.905114615727247 | 0.863949096911017 | SPRY2/EGFR/EPS8/AIF1L/RAC1/EPHA2/SH3BGRL3/PDE | 17 | FALSE | FALSE |
| robust_down | CC | GO:0031091 | platelet alpha granule | 14/1877 | 69/11342 | 0.243323725760099 | 0.921861625814456 | 0.879934436214347 | SERPING1/CD109/SERPINA5/MMRN1/SYTL4/CD9/SRGN/ | 14 | FALSE | FALSE |
| robust_down | CC | GO:0032040 | small-subunit processome | 14/1877 | 69/11342 | 0.243323725760099 | 0.921861625814456 | 0.879934436214347 | RPS5/DHX37/TBL3/UTP18/RPS6/RPS12/XRCC5/IMP4/DN | 14 | FALSE | FALSE |
| robust_down | CC | GO:0090533 | cation-transporting ATPase complex | 7/1877 | 31/11342 | 0.244110350108068 | 0.921861625814456 | 0.879934436214347 | ATP6V0A1/ATP2A2/KCNJ8/ATP1A1/ATP6AP2/SPAAR/AT | 7 | FALSE | FALSE |
| robust_down | CC | GO:0030867 | rough endoplasmic reticulum membrane | 6/1877 | 26/11342 | 0.252145163791892 | 0.921861625814456 | 0.879934436214347 | SEC63/ALG5/ZC3H12A/SRPRB/PI4KB/EPM2A | 6 | FALSE | FALSE |
| robust_down | CC | GO:0036452 | ESCRT complex | 6/1877 | 26/11342 | 0.252145163791892 | 0.921861625814456 | 0.879934436214347 | HGS/VPS37C/UEVLD/UBAP1/CHMP3/STAM2 | 6 | FALSE | FALSE |
| robust_down | CC | GO:0043197 | dendritic spine | 23/1877 | 120/11342 | 0.252184722574012 | 0.921861625814456 | 0.879934436214347 | NEGR1/PALM/LPAR1/DAGLA/BAIAP2/LZTS3/DVL1/PPP3 | 23 | FALSE | FALSE |
| robust_down | CC | GO:0030057 | desmosome | 5/1877 | 21/11342 | 0.259845160021958 | 0.921861625814456 | 0.879934436214347 | JUP/PKP4/PPL/DSG2/DSP | 5 | FALSE | FALSE |
| robust_down | CC | GO:0042734 | presynaptic membrane | 19/1877 | 98/11342 | 0.260718347709743 | 0.921861625814456 | 0.879934436214347 | CADPS2/NLGN2/PTPRS/LPAR1/DENND1A/UNC13B/NAPA | 19 | FALSE | FALSE |
| robust_down | CC | GO:0032154 | cleavage furrow | 8/1877 | 37/11342 | 0.260845249182274 | 0.921861625814456 | 0.879934436214347 | ICAM2/PPP1CC/PKN1/RAB11A/PLCD3/MASTL/RHOB/RH | 8 | FALSE | FALSE |
| robust_down | CC | GO:0097731 | 9+0 non-motile cilium | 14/1877 | 70/11342 | 0.261143119859673 | 0.921861625814456 | 0.879934436214347 | WDR19/C1orf115/MYO7A/CEP250/TOPORS/GNAQ/BBS7 | 14 | FALSE | FALSE |
| robust_down | CC | GO:0044309 | neuron spine | 23/1877 | 121/11342 | 0.265789069090688 | 0.921861625814456 | 0.879934436214347 | NEGR1/PALM/LPAR1/DAGLA/BAIAP2/LZTS3/DVL1/PPP3 | 23 | FALSE | FALSE |
| robust_down | CC | GO:0036464 | cytoplasmic ribonucleoprotein granule | 38/1877 | 207/11342 | 0.266052958415696 | 0.921861625814456 | 0.879934436214347 | MCRIP2/SYNE1/CTSH/EIF4EBP2/EIF3B/UBAP2/RPLP0/ | 38 | FALSE | FALSE |
| robust_down | CC | GO:0016471 | vacuolar proton-transporting V-type ATPase complex | 4/1877 | 16/11342 | 0.266374946309645 | 0.921861625814456 | 0.879934436214347 | ATP6V0A1/ATP6AP2/SPAAR/ATP6V0A2 | 4 | FALSE | FALSE |
| robust_down | CC | GO:0030014 | CCR4-NOT complex | 4/1877 | 16/11342 | 0.266374946309645 | 0.921861625814456 | 0.879934436214347 | TNKS1BP1/CNOT10/ZFP36/PATL1 | 4 | FALSE | FALSE |
| robust_down | CC | GO:0160232 | INTAC complex | 4/1877 | 16/11342 | 0.266374946309645 | 0.921861625814456 | 0.879934436214347 | INTS1/INTS6/INTS12/INTS8 | 4 | FALSE | FALSE |
| robust_down | CC | GO:0000931 | gamma-tubulin ring complex | 3/1877 | 11/11342 | 0.269422434084794 | 0.921861625814456 | 0.879934436214347 | CDK5RAP2/TUBG1/TUBGCP4 | 3 | FALSE | FALSE |

| set | ONTOLOGY | ID | Description | GeneRatio | BgRatio | pvalue | p.adjust | qvalue | geneID | Count | contains_NPPA | contains_NPPB |
|---|---|---|---|---|---|---|---|---|---|---|---|---|
| robust_down | CC | GO:0005652 | nuclear lamina | 3/1877 | 11/11342 | 0.269422434084794 | 0.921861625814456 | 0.879934436214347 | CASK/RNF220/SUV39H1 | 3 | FALSE | FALSE |
| robust_down | CC | GO:0016327 | apicolateral plasma membrane | 3/1877 | 11/11342 | 0.269422434084794 | 0.921861625814456 | 0.879934436214347 | PALM/THBD/KRT8 | 3 | FALSE | FALSE |
| robust_down | CC | GO:0042555 | MCM complex | 3/1877 | 11/11342 | 0.269422434084794 | 0.921861625814456 | 0.879934436214347 | MCMBP/MCM8/MCM9 | 3 | FALSE | FALSE |
| robust_down | CC | GO:0044545 | NSL complex | 3/1877 | 11/11342 | 0.269422434084794 | 0.921861625814456 | 0.879934436214347 | HCFC1/KANSL1/PHF20 | 3 | FALSE | FALSE |
| robust_down | CC | GO:0044666 | MLL3/4 complex | 3/1877 | 11/11342 | 0.269422434084794 | 0.921861625814456 | 0.879934436214347 | RBBP5/KMT2D/KMT2C | 3 | FALSE | FALSE |
| robust_down | CC | GO:0097470 | ribbon synapse | 3/1877 | 11/11342 | 0.269422434084794 | 0.921861625814456 | 0.879934436214347 | NLGN2/ATP2A2/NPHP4 | 3 | FALSE | FALSE |
| robust_down | CC | GO:0031234 | extrinsic component of cytoplasmic side of plasma mem | 7/1877 | 32/11342 | 0.271312832350918 | 0.923338832678124 | 0.881344458231052 | GNAQ/GNB2/GNA11/MCF2L/GNA13/GNA12/GNAI3 | 7 | FALSE | FALSE |
| robust_down | CC | GO:0000791 | euchromatin | 9/1877 | 43/11342 | 0.274434496678313 | 0.928968109076855 | 0.886717709503808 | KLF4/SP1/CECR2/SETD5/SIRT1/ICE1/RRP1B/ALKBH1/ELL | 9 | FALSE | FALSE |
| robust_down | CC | GO:0043296 | apical junction complex | 20/1877 | 105/11342 | 0.281015408779303 | 0.945893172161041 | 0.902873003775568 | PMP22/JUP/WNK3/DLG3/PARD3/ACTB/CLDND1/NECTIN | 20 | FALSE | FALSE |
| robust_down | CC | GO:0016235 | aggresome | 6/1877 | 27/11342 | 0.282423079839553 | 0.945893172161041 | 0.902873003775568 | XRN2/PRDM16/PSEN1/EPS15/RANGAP1/SLC2A3 | 6 | FALSE | FALSE |
| robust_down | CC | GO:0005905 | clathrin-coated pit | 13/1877 | 66/11342 | 0.291051537481837 | 0.968398615526805 | 0.924354877047287 | AP2A2/SH3BP4/LRP10/STON1/LDLR/TBC1D5/ARRB2/EPS | 13 | FALSE | FALSE |
| robust_down | CC | GO:0098793 | presynapse | 73/1877 | 414/11342 | 0.29220242585406 | 0.968398615526805 | 0.924354877047287 | CADPS2/NLGN2/ATP6V0A1/PTPRS/AP2A2/LPAR1/DOC2[illegible] | 73 | FALSE | FALSE |
| robust_down | CC | GO:0005771 | multivesicular body | 9/1877 | 44/11342 | 0.298480465638908 | 0.975859421773202 | 0.931476358356727 | GFRA1/EGFR/CTSH/TPT1/HGS/RAB11A/CD63/STEAP3/C | 9 | FALSE | FALSE |
| robust_down | CC | GO:0098636 | protein complex involved in cell adhesion | 9/1877 | 44/11342 | 0.298480465638908 | 0.975859421773202 | 0.931476358356727 | MMRN2/MMRN1/ITGB4/LAMB1/PLAUR/LAMC1/ITGA5/ | 9 | FALSE | FALSE |
| robust_down | CC | GO:0030135 | coated vesicle | 44/1877 | 245/11342 | 0.299078558963667 | 0.975859421773202 | 0.931476358356727 | SREBF1/EGFR/STX5/ATP6V0A1/APOB/AP2A2/SH3BP4/D | 44 | FALSE | FALSE |
| robust_down | CC | GO:0005770 | late endosome | 45/1877 | 251/11342 | 0.300785546966745 | 0.976396160153586 | 0.931988685338253 | GFRA1/EGFR/MCOLN1/CTSH/RASGEF1B/RAB22A/WDR8 | 45 | FALSE | FALSE |
| robust_down | CC | GO:0000930 | gamma-tubulin complex | 4/1877 | 17/11342 | 0.306381360795907 | 0.98948674175413 | 0.944483894182872 | CDK5RAP2/TOPORS/TUBG1/TUBGCP4 | 4 | FALSE | FALSE |
| robust_down | CC | GO:0045211 | postsynaptic membrane | 29/1877 | 159/11342 | 0.312791983315716 | 0.999893668345172 | 0.954417503334379 | CADPS2/CLSTN2/MUSK/PTCH1/NLGN2/PLXNB1/PTPRS/S | 29 | FALSE | FALSE |
| robust_down | CC | GO:0030496 | midbody | 30/1877 | 165/11342 | 0.315348598143007 | 0.999893668345172 | 0.954417503334379 | RACK1/PTCH1/SSNA1/PKP4/RASGEF1B/KEAP1/BCL3/CC | 30 | FALSE | FALSE |
| robust_down | CC | GO:0008540 | proteasome regulatory particle, base subcomplex | 3/1877 | 12/11342 | 0.318371751302098 | 0.999893668345172 | 0.954417503334379 | PSMC5/PSMC3/PSMD4 | 3 | FALSE | FALSE |
| robust_down | CC | GO:0032433 | filopodium tip | 3/1877 | 12/11342 | 0.318371751302098 | 0.999893668345172 | 0.954417503334379 | FMR1/AP2A1/MYO5A | 3 | FALSE | FALSE |
| robust_down | CC | GO:0045120 | pronucleus | 3/1877 | 12/11342 | 0.318371751302098 | 0.999893668345172 | 0.954417503334379 | RIF1/TET3/AKAP8 | 3 | FALSE | FALSE |
| robust_down | CC | GO:0098533 | ATPase dependent transmembrane transport complex | 7/1877 | 34/11342 | 0.327763888911941 | 0.999893668345172 | 0.954417503334379 | ATP6V0A1/ATP2A2/KCNJ8/ATP1A1/ATP6AP2/SPAAR/AT | 7 | FALSE | FALSE |
| robust_down | CC | GO:0030131 | clathrin adaptor complex | 5/1877 | 23/11342 | 0.329176319811077 | 0.999893668345172 | 0.954417503334379 | AP2A2/STON1/TBC1D5/EPS15/AP2A1 | 5 | FALSE | FALSE |
| robust_down | CC | GO:0000228 | nuclear chromosome | 31/1877 | 172/11342 | 0.330307799932198 | 0.999893668345172 | 0.954417503334379 | POLE/RAD1/ING1/POLA1/SYN1/SETD5/YY1AP1/CHRAC1 | 31 | FALSE | FALSE |
| robust_down | CC | GO:0032153 | cell division site | 8/1877 | 40/11342 | 0.33892273454513 | 0.999893668345172 | 0.954417503334379 | ICAM2/PPP1CC/PKN1/RAB11A/PLCD3/MASTL/RHOB/RH | 8 | FALSE | FALSE |
| robust_down | CC | GO:0030863 | cortical cytoskeleton | 16/1877 | 86/11342 | 0.345824764553083 | 0.999893668345172 | 0.954417503334379 | GSN/MLPH/DBN1/FLOT2/LASP1/ACTB/EZR/CAP1/TMO | 16 | FALSE | FALSE |
| robust_down | CC | GO:0031528 | microvillus membrane | 4/1877 | 18/11342 | 0.346926240678031 | 0.999893668345172 | 0.954417503334379 | EZR/PTPRH/AMN1/SLC7A8 | 4 | FALSE | FALSE |
| robust_down | CC | GO:0032039 | integrator complex | 4/1877 | 18/11342 | 0.346926240678031 | 0.999893668345172 | 0.954417503334379 | INTS1/INTS6/INTS12/INTS8 | 4 | FALSE | FALSE |
| robust_down | CC | GO:0033176 | proton-transporting V-type ATPase complex | 4/1877 | 18/11342 | 0.346926240678031 | 0.999893668345172 | 0.954417503334379 | ATP6V0A1/ATP6AP2/SPAAR/ATP6V0A2 | 4 | FALSE | FALSE |
| robust_down | CC | GO:0034358 | plasma lipoprotein particle | 4/1877 | 18/11342 | 0.346926240678031 | 0.999893668345172 | 0.954417503334379 | PLTP/APOB/LDLR/HDLBP | 4 | FALSE | FALSE |
| robust_down | CC | GO:0048787 | presynaptic active zone membrane | 4/1877 | 18/11342 | 0.346926240678031 | 0.999893668345172 | 0.954417503334379 | NAPA/NECTIN1/KCNJ8/ITGA3 | 4 | FALSE | FALSE |
| robust_down | CC | GO:0098845 | postsynaptic endosome | 4/1877 | 18/11342 | 0.346926240678031 | 0.999893668345172 | 0.954417503334379 | AGAP1/RAB11A/VPS26B/ZDHHC2 | 4 | FALSE | FALSE |
| robust_down | CC | GO:1990777 | lipoprotein particle | 4/1877 | 18/11342 | 0.346926240678031 | 0.999893668345172 | 0.954417503334379 | PLTP/APOB/LDLR/HDLBP | 4 | FALSE | FALSE |
| robust_down | CC | GO:1904949 | ATPase complex | 20/1877 | 110/11342 | 0.359813745928717 | 0.999893668345172 | 0.954417503334379 | ATP6V0A1/CECR2/MTA2/YY1AP1/CHRAC1/TRRAP/SF3B | 20 | FALSE | FALSE |
| robust_down | CC | GO:0099523 | presynaptic cytosol | 5/1877 | 24/11342 | 0.364548259285726 | 0.999893668345172 | 0.954417503334379 | BAIAP2/SENP1/GDI1/FBXO45/HTT | 5 | FALSE | FALSE |
| robust_down | CC | GO:0005637 | nuclear inner membrane | 8/1877 | 41/11342 | 0.365754059347649 | 0.999893668345172 | 0.954417503334379 | TMEM201/TMPO/LEMD3/SIRT1/SMAD3/SIGMAR1/SUN[illegible] | 8 | FALSE | FALSE |
| robust_down | CC | GO:0008076 | voltage-gated potassium channel complex | 8/1877 | 41/11342 | 0.365754059347649 | 0.999893668345172 | 0.954417503334379 | KCNIP2/AKAP9/KCNAB2/HCN2/KCNJ8/KCNIP3/KCND3/K | 8 | FALSE | FALSE |
| robust_down | CC | GO:0031594 | neuromuscular junction | 12/1877 | 64/11342 | 0.366956568022716 | 0.999893668345172 | 0.954417503334379 | MUSK/LAMA5/UNC13B/NAPA/SYNGR2/DLG3/PSEN1/CD | 12 | FALSE | FALSE |
| robust_down | CC | GO:0030688 | preribosome, small subunit precursor | 3/1877 | 13/11342 | 0.367395378162486 | 0.999893668345172 | 0.954417503334379 | RRP1/RRP1B/FTSJ3 | 3 | FALSE | FALSE |
| robust_down | CC | GO:0031527 | filopodium membrane | 3/1877 | 13/11342 | 0.367395378162486 | 0.999893668345172 | 0.954417503334379 | PALM/UTRN/ITGA3 | 3 | FALSE | FALSE |
| robust_down | CC | GO:0035060 | brahma complex | 3/1877 | 13/11342 | 0.367395378162486 | 0.999893668345172 | 0.954417503334379 | ACTB/SMARCD2/ARID1B | 3 | FALSE | FALSE |
| robust_down | CC | GO:0035859 | Seh1-associated complex | 3/1877 | 13/11342 | 0.367395378162486 | 0.999893668345172 | 0.954417503334379 | SZT2/CASTOR2/SEH1L | 3 | FALSE | FALSE |
| robust_down | CC | GO:0036020 | endolysosome membrane | 3/1877 | 13/11342 | 0.367395378162486 | 0.999893668345172 | 0.954417503334379 | AP2A2/LDLR/AP2A1 | 3 | FALSE | FALSE |
| robust_down | CC | GO:0048188 | Set1C/COMPASS complex | 3/1877 | 13/11342 | 0.367395378162486 | 0.999893668345172 | 0.954417503334379 | SETD1A/HCFC1/RBBP5 | 3 | FALSE | FALSE |
| robust_down | CC | GO:0101002 | ficolin-1-rich granule | 27/1877 | 152/11342 | 0.375534044534372 | 0.999893668345172 | 0.954417503334379 | GSN/ATP6V0A1/CDK13/JUP/CTSH/AP2A2/CST3/RAC1/C | 27 | FALSE | FALSE |
| robust_down | CC | GO:0071339 | MLL1 complex | 6/1877 | 30/11342 | 0.376731889671554 | 0.999893668345172 | 0.954417503334379 | HCFC1/KANSL1/RBBP5/PHF20/TEX10/E2F6 | 6 | FALSE | FALSE |
| robust_down | CC | GO:0098984 | neuron to neuron synapse | 49/1877 | 282/11342 | 0.377225605950412 | 0.999893668345172 | 0.954417503334379 | CLSTN2/GPSM2/NEGR1/PALM/EPS8/NLGN2/PTPRS/LNX | 49 | FALSE | FALSE |
| robust_down | CC | GO:0070603 | SWI/SNF superfamily-type complex | 16/1877 | 88/11342 | 0.382508580392759 | 0.999893668345172 | 0.954417503334379 | CECR2/MTA2/YY1AP1/CHRAC1/TRRAP/SF3B1/ACTB/BA | 16 | FALSE | FALSE |
| robust_down | CC | GO:0030119 | AP-type membrane coat adaptor complex | 7/1877 | 36/11342 | 0.38575651028099 | 0.999893668345172 | 0.954417503334379 | AP2A2/STON1/AP5B1/AP3S2/TBC1D5/EPS15/AP2A1 | 7 | FALSE | FALSE |
| robust_down | CC | GO:0005790 | smooth endoplasmic reticulum | 4/1877 | 19/11342 | 0.387532704093708 | 0.999893668345172 | 0.954417503334379 | APOB/PSEN1/STX17/RYR2 | 4 | FALSE | FALSE |
| robust_down | CC | GO:0097060 | synaptic membrane | 42/1877 | 242/11342 | 0.393154232897616 | 0.999893668345172 | 0.954417503334379 | CADPS2/CLSTN2/PALM/MUSK/PTCH1/NLGN2/PLXNB1/[illegible] | 42 | FALSE | FALSE |
| robust_down | CC | GO:0030686 | 90S preribosome | 5/1877 | 25/11342 | 0.39997395360743 | 0.999893668345172 | 0.954417503334379 | TBL3/UTP18/IMP4/NOL6/WDR12 | 5 | FALSE | FALSE |
| robust_down | CC | GO:0051233 | spindle midzone | 5/1877 | 25/11342 | 0.39997395360743 | 0.999893668345172 | 0.954417503334379 | PKP4/CCDC69/RIF1/HNRNPU/ARL8A | 5 | FALSE | FALSE |
| robust_down | CC | GO:0016234 | inclusion body | 11/1877 | 60/11342 | 0.406871150546967 | 0.999893668345172 | 0.954417503334379 | ATF4/KEAP1/XRN2/PRDM16/NUP153/PSMC5/PSEN1/EP | 11 | FALSE | FALSE |
| robust_down | CC | GO:0030864 | cortical actin cytoskeleton | 11/1877 | 60/11342 | 0.406871150546967 | 0.999893668345172 | 0.954417503334379 | GSN/MLPH/FLOT2/LASP1/CAP1/SPTBN1/MYADM/SNX9 | 11 | FALSE | FALSE |
| robust_down | CC | GO:0001917 | photoreceptor inner segment | 6/1877 | 31/11342 | 0.40856105916679 | 0.999893668345172 | 0.954417503334379 | MYO7A/CEP250/DRAM2/STX3/ATP1A1/RDH11 | 6 | FALSE | FALSE |
| robust_down | CC | GO:0044665 | MLL1/2 complex | 6/1877 | 31/11342 | 0.40856105916679 | 0.999893668345172 | 0.954417503334379 | HCFC1/KANSL1/RBBP5/PHF20/TEX10/E2F6 | 6 | FALSE | FALSE |
| robust_down | CC | GO:0035097 | histone methyltransferase complex | 12/1877 | 66/11342 | 0.410173875799026 | 0.999893668345172 | 0.954417503334379 | KDM1A/SETD1A/HCFC1/KANSL1/RBBP5/SIRT1/KMT2D/ | 12 | FALSE | FALSE |
| robust_down | CC | GO:0140168 | nuclear ribonucleoprotein granule | 71/1877 | 417/11342 | 0.415526245314746 | 0.999893668345172 | 0.954417503334379 | BRD2/GRK5/HIF3A/MAML2/ATP6V0A1/CDK13/WRN/MA | 71 | FALSE | FALSE |
| robust_down | CC | GO:0005677 | chromatin silencing complex | 3/1877 | 14/11342 | 0.415748671765746 | 0.999893668345172 | 0.954417503334379 | SIRT1/BAZ2A/SUV39H1 | 3 | FALSE | FALSE |
| robust_down | CC | GO:0090571 | RNA polymerase II transcription repressor complex | 3/1877 | 14/11342 | 0.415748671765746 | 0.999893668345172 | 0.954417503334379 | CTNNBIP1/FOXO3/LIN52 | 3 | FALSE | FALSE |

| set | ONTOLOGY | ID | Description | GeneRatio | BgRatio | pvalue | p.adjust | qvalue | geneID | Count | contains_NPPA | contains_NPPB |
|---|---|---|---|---|---|---|---|---|---|---|---|---|
| robust_down | CC | GO:1990498 | mitotic spindle microtubule | 3/1877 | 14/11342 | 0.415748671765746 | 0.999893668345172 | 0.954417503334379 | TUBG1/HNRNPU/HAUS2 | 3 | FALSE | FALSE |
| robust_down | CC | GO:0034705 | potassium channel complex | 9/1877 | 49/11342 | 0.423718655108707 | 0.999893668345172 | 0.954417503334379 | KCNIP2/KCNJ11/AKAP9/KCNAB2/HCN2/KCNJ8/KCNIP3/ | 9 | FALSE | FALSE |
| robust_down | CC | GO:0070821 | tertiary granule membrane | 9/1877 | 49/11342 | 0.423718655108707 | 0.999893668345172 | 0.954417503334379 | TSPAN14/PTAFR/KCNAB2/STOM/PTPRB/CYBB/VAMP8/A | 9 | FALSE | FALSE |
| robust_down | CC | GO:0000164 | protein phosphatase type 1 complex | 4/1877 | 20/11342 | 0.427776513741576 | 0.999893668345172 | 0.954417503334379 | PPP1CC/TOX4/NCK1/PPP1R3F | 4 | FALSE | FALSE |
| robust_down | CC | GO:0097038 | perinuclear endoplasmic reticulum | 4/1877 | 20/11342 | 0.427776513741576 | 0.999893668345172 | 0.954417503334379 | NOX4/CYBB/OSBPL1A/BCAP31 | 4 | FALSE | FALSE |
| robust_down | CC | GO:0099572 | postsynaptic specialization | 45/1877 | 263/11342 | 0.42812172823501 | 0.999893668345172 | 0.954417503334379 | CLSTN2/GPSM2/NEGR1/PALM/EPS8/NLGN2/PTPRS/PKP[illegible] | 45 | FALSE | FALSE |
| robust_down | CC | GO:0099634 | postsynaptic specialization membrane | 13/1877 | 73/11342 | 0.433811291024732 | 0.999893668345172 | 0.954417503334379 | CLSTN2/NLGN2/PTPRS/DAGLA/NEO1/AKAP9/ADCY1/SIG | 13 | FALSE | FALSE |
| robust_down | CC | GO:0005689 | U12-type spliceosomal complex | 5/1877 | 26/11342 | 0.435171284515891 | 0.999893668345172 | 0.954417503334379 | SF3B2/SNRNP35/PHF5A/SF3B1/RBM41 | 5 | FALSE | FALSE |
| robust_down | CC | GO:0032839 | dendrite cytoplasm | 5/1877 | 26/11342 | 0.435171284515891 | 0.999893668345172 | 0.954417503334379 | BAIAP2/FLOT2/ABHD12/KIF5C/ZC3H14 | 5 | FALSE | FALSE |
| robust_down | CC | GO:0014069 | postsynaptic density | 42/1877 | 246/11342 | 0.438404082277838 | 0.999893668345172 | 0.954417503334379 | CLSTN2/GPSM2/NEGR1/PALM/EPS8/PTPRS/PKP4/DAGL[illegible] | 42 | FALSE | FALSE |
| robust_down | CC | GO:0030665 | clathrin-coated vesicle membrane | 17/1877 | 97/11342 | 0.439431221409955 | 0.999893668345172 | 0.954417503334379 | EGFR/ATP6V0A1/APOB/AP2A2/DENND1A/IGF2R/AREG/[illegible] | 17 | FALSE | FALSE |
| robust_down | CC | GO:0032391 | photoreceptor connecting cilium | 6/1877 | 32/11342 | 0.44023372689353 | 0.999893668345172 | 0.954417503334379 | WDR19/MYO7A/TOPORS/IFT122/IFT140/NPHP4 | 6 | FALSE | FALSE |
| robust_down | CC | GO:0016459 | myosin complex | 7/1877 | 38/11342 | 0.443935326287919 | 0.999893668345172 | 0.954417503334379 | MYO7A/MYO9B/MYH6/MYO5C/MYL6/MYO1E/MYO5A | 7 | FALSE | FALSE |
| robust_down | CC | GO:0060076 | excitatory synapse | 7/1877 | 38/11342 | 0.443935326287919 | 0.999893668345172 | 0.954417503334379 | CADPS2/NLGN2/BAIAP2/SHISA6/CBLN1/GIT1/ITGA3 | 7 | FALSE | FALSE |
| robust_down | CC | GO:0031902 | late endosome membrane | 24/1877 | 140/11342 | 0.459934162361633 | 0.999893668345172 | 0.954417503334379 | MCOLN1/WDR81/SNX16/LAPTM4A/HGS/NPC1/ANXA2/[illegible] | 24 | FALSE | FALSE |
| robust_down | CC | GO:0031466 | Cul5-RING ubiquitin ligase complex | 3/1877 | 15/11342 | 0.462828536762164 | 0.999893668345172 | 0.954417503334379 | ANKRD9/ARIH2/ASB11 | 3 | FALSE | FALSE |
| robust_down | CC | GO:0098992 | neuronal dense core vesicle | 3/1877 | 15/11342 | 0.462828536762164 | 0.999893668345172 | 0.954417503334379 | DVL1/STXBP5/VPS13A | 3 | FALSE | FALSE |
| robust_down | CC | GO:0016469 | proton-transporting two-sector ATPase complex | 4/1877 | 21/11342 | 0.46728977344031 | 0.999893668345172 | 0.954417503334379 | ATP6V0A1/ATP6AP2/SPAAR/ATP6V0A2 | 4 | FALSE | FALSE |
| robust_down | CC | GO:0030990 | intraciliary transport particle | 4/1877 | 21/11342 | 0.46728977344031 | 0.999893668345172 | 0.954417503334379 | WDR19/IFT122/IFT140/WDR35 | 4 | FALSE | FALSE |
| robust_down | CC | GO:0032994 | protein-lipid complex | 4/1877 | 21/11342 | 0.46728977344031 | 0.999893668345172 | 0.954417503334379 | PLTP/APOB/LDLR/HDLBP | 4 | FALSE | FALSE |
| robust_down | CC | GO:0046930 | pore complex | 4/1877 | 21/11342 | 0.46728977344031 | 0.999893668345172 | 0.954417503334379 | TOMM40/SLC25A4/C7/VDAC2 | 4 | FALSE | FALSE |
| robust_down | CC | GO:0005681 | spliceosomal complex | 32/1877 | 189/11342 | 0.474029465300659 | 0.999893668345172 | 0.954417503334379 | CWF19L2/PRPF8/HNRNPA2B1/SNRNP200/RHEB/SART1/ | 32 | FALSE | FALSE |
| robust_down | CC | GO:0008287 | protein serine/threonine phosphatase complex | 9/1877 | 51/11342 | 0.474112270161779 | 0.999893668345172 | 0.954417503334379 | PPP2R5A/PPP3CA/PPP1CC/PPP2R5D/PPP2R2D/TOX4/N[illegible] | 9 | FALSE | FALSE |
| robust_down | CC | GO:0012507 | ER to Golgi transport vesicle membrane | 9/1877 | 51/11342 | 0.474112270161779 | 0.999893668345172 | 0.954417503334379 | SREBF1/STX5/MCFD2/AREG/SEC22B/SEC24C/SEC23B/SE | 9 | FALSE | FALSE |
| robust_down | CC | GO:1903293 | phosphatase complex | 9/1877 | 51/11342 | 0.474112270161779 | 0.999893668345172 | 0.954417503334379 | PPP2R5A/PPP3CA/PPP1CC/PPP2R5D/PPP2R2D/TOX4/N[illegible] | 9 | FALSE | FALSE |
| robust_down | CC | GO:0000781 | chromosome, telomeric region | 22/1877 | 129/11342 | 0.475208308063505 | 0.999893668345172 | 0.954417503334379 | KDM1A/WRN/MTA2/HNRNPA2B1/RIF1/SIRT1/PPP1CC/[illegible] | 22 | FALSE | FALSE |
| robust_down | CC | GO:0005814 | centriole | 22/1877 | 129/11342 | 0.475208308063505 | 0.999893668345172 | 0.954417503334379 | CNTLN/SSNA1/CEP250/TOPORS/CEP152/HERC2/NEDD1/ | 22 | FALSE | FALSE |
| robust_down | CC | GO:0000123 | histone acetyltransferase complex | 14/1877 | 81/11342 | 0.47536189579671 | 0.999893668345172 | 0.954417503334379 | BRPF3/CREBBP/EP300/JADE3/JADE2/HCFC1/EPC1/KANS | 14 | FALSE | FALSE |
| robust_down | CC | GO:0019898 | extrinsic component of membrane | 19/1877 | 111/11342 | 0.475410348070242 | 0.999893668345172 | 0.954417503334379 | GFRA1/JUP/PPP3CA/CDH19/SYN1/AKAP9/GNAQ/PIK3R | 19 | FALSE | FALSE |
| robust_down | CC | GO:0032279 | asymmetric synapse | 43/1877 | 256/11342 | 0.483652253545892 | 0.999893668345172 | 0.954417503334379 | CLSTN2/GPSM2/NEGR1/PALM/EPS8/PTPRS/PKP4/DAGL[illegible] | 43 | FALSE | FALSE |
| robust_down | CC | GO:0005643 | nuclear pore | 14/1877 | 82/11342 | 0.495141404478444 | 0.999893668345172 | 0.954417503334379 | POM121/AHCTF1/NUP205/NUP214/NUP153/NUP160/N | 14 | FALSE | FALSE |
| robust_down | CC | GO:0120111 | neuron projection cytoplasm | 13/1877 | 76/11342 | 0.495798852722286 | 0.999893668345172 | 0.954417503334379 | EIF4EBP2/BAIAP2/SYBU/AP3S2/FLOT2/FMR1/ARL8A/A | 13 | FALSE | FALSE |
| robust_down | CC | GO:0005778 | peroxisomal membrane | 10/1877 | 58/11342 | 0.498074987015353 | 0.999893668345172 | 0.954417503334379 | HSD17B4/ACSL1/MGST1/TMEM135/SYT7/RAB8B/PEX11 | 10 | FALSE | FALSE |
| robust_down | CC | GO:0031903 | microbody membrane | 10/1877 | 58/11342 | 0.498074987015353 | 0.999893668345172 | 0.954417503334379 | HSD17B4/ACSL1/MGST1/TMEM135/SYT7/RAB8B/PEX11 | 10 | FALSE | FALSE |
| robust_down | CC | GO:0098553 | lumenal side of endoplasmic reticulum membrane | 5/1877 | 28/11342 | 0.503897425039486 | 0.999893668345172 | 0.954417503334379 | ALG12/HM13/PKD2/ALG8/BCAP31 | 5 | FALSE | FALSE |
| robust_down | CC | GO:0031904 | endosome lumen | 4/1877 | 22/11342 | 0.505761771547595 | 0.999893668345172 | 0.954417503334379 | APOB/CTSH/NGF/CD63 | 4 | FALSE | FALSE |
| robust_down | CC | GO:0044295 | axonal growth cone | 4/1877 | 22/11342 | 0.505761771547595 | 0.999893668345172 | 0.954417503334379 | PTCH1/SHTN1/OLFM1/KIF5C | 4 | FALSE | FALSE |
| robust_down | CC | GO:0000159 | protein phosphatase type 2A complex | 3/1877 | 16/11342 | 0.508163980712745 | 0.999893668345172 | 0.954417503334379 | PPP2R5A/PPP2R5D/PPP2R2D | 3 | FALSE | FALSE |
| robust_down | CC | GO:0005828 | kinetochore microtubule | 3/1877 | 16/11342 | 0.508163980712745 | 0.999893668345172 | 0.954417503334379 | ZW10/RAB11A/CHMP3 | 3 | FALSE | FALSE |
| robust_down | CC | GO:0031514 | motile cilium | 19/1877 | 113/11342 | 0.509171824024057 | 0.999893668345172 | 0.954417503334379 | SPATA6/WDR19/SSNA1/CTSH/ADAM15/ANXA1/CFAP77[illegible] | 19 | FALSE | FALSE |
| robust_down | CC | GO:0005736 | RNA polymerase I complex | 2/1877 | 10/11342 | 0.511449218109206 | 0.999893668345172 | 0.954417503334379 | POLR1C/POLR1D | 2 | FALSE | FALSE |
| robust_down | CC | GO:0005921 | gap junction | 2/1877 | 10/11342 | 0.511449218109206 | 0.999893668345172 | 0.954417503334379 | DBN1/GJA4 | 2 | FALSE | FALSE |
| robust_down | CC | GO:0017119 | Golgi transport complex | 2/1877 | 10/11342 | 0.511449218109206 | 0.999893668345172 | 0.954417503334379 | COG2/COG1 | 2 | FALSE | FALSE |
| robust_down | CC | GO:0031588 | nucleotide-activated protein kinase complex | 2/1877 | 10/11342 | 0.511449218109206 | 0.999893668345172 | 0.954417503334379 | PRKAB1/PRKAR2A | 2 | FALSE | FALSE |
| robust_down | CC | GO:0034364 | high-density lipoprotein particle | 2/1877 | 10/11342 | 0.511449218109206 | 0.999893668345172 | 0.954417503334379 | PLTP/HDLBP | 2 | FALSE | FALSE |
| robust_down | CC | GO:0035631 | CD40 receptor complex | 2/1877 | 10/11342 | 0.511449218109206 | 0.999893668345172 | 0.954417503334379 | BIRC2/RNF31 | 2 | FALSE | FALSE |
| robust_down | CC | GO:0042588 | zymogen granule | 2/1877 | 10/11342 | 0.511449218109206 | 0.999893668345172 | 0.954417503334379 | STX3/VAMP8 | 2 | FALSE | FALSE |
| robust_down | CC | GO:1990351 | transporter complex | 45/1877 | 271/11342 | 0.515949863201141 | 0.999893668345172 | 0.954417503334379 | EPS8/CLCN7/ATP6V0A1/KCNIP2/CACNA1H/ATP11C/MT- | 45 | FALSE | FALSE |
| robust_down | CC | GO:0000118 | histone deacetylase complex | 13/1877 | 77/11342 | 0.51616073552118 | 0.999893668345172 | 0.954417503334379 | ING1/MTA2/SETD5/SAP30/NRIP1/TRRAP/BRMS1/KDM3 | 13 | FALSE | FALSE |
| robust_down | CC | GO:0030134 | COPII-coated ER to Golgi transport vesicle | 13/1877 | 77/11342 | 0.51616073552118 | 0.999893668345172 | 0.954417503334379 | SREBF1/STX5/MCFD2/AREG/SEC22B/ERGIC1/SEC24C/SE | 13 | FALSE | FALSE |
| robust_down | CC | GO:0016607 | nuclear speck | 61/1877 | 368/11342 | 0.516855842280261 | 0.999893668345172 | 0.954417503334379 | BRD2/GRK5/HIF3A/MAML2/ATP6V0A1/CDK13/WRN/MA | 61 | FALSE | FALSE |
| robust_down | CC | GO:0045111 | intermediate filament cytoskeleton | 11/1877 | 65/11342 | 0.519407075243932 | 0.999893668345172 | 0.954417503334379 | JUP/PPL/MMP14/KRT8/PLEC/TLK2/PRKCE/EXD2/DSP/N[illegible] | 11 | FALSE | FALSE |
| robust_down | CC | GO:0099023 | vesicle tethering complex | 10/1877 | 59/11342 | 0.521319178228479 | 0.999893668345172 | 0.954417503334379 | ZW10/TGFBRAP1/RINT1/AKTIP/VPS53/COG2/VPS54/EX | 10 | FALSE | FALSE |
| robust_down | CC | GO:0030118 | clathrin coat | 7/1877 | 41/11342 | 0.528949958640379 | 0.999893668345172 | 0.954417503334379 | AP2A2/IGF2R/STON1/TBC1D5/EPS15/AP2A1/EPS15L1 | 7 | FALSE | FALSE |
| robust_down | CC | GO:1902495 | transmembrane transporter complex | 42/1877 | 254/11342 | 0.529159082604769 | 0.999893668345172 | 0.954417503334379 | EPS8/CLCN7/ATP6V0A1/KCNIP2/CACNA1H/MT-ND1/SCN | 42 | FALSE | FALSE |
| robust_down | CC | GO:0016605 | PML body | 16/1877 | 96/11342 | 0.530461531275154 | 0.999893668345172 | 0.954417503334379 | MORC3/SKI/ELF4/MKNK2/TOPORS/SIRT1/MLIP/DAXX/R | 16 | FALSE | FALSE |
| robust_down | CC | GO:0031248 | protein acetyltransferase complex | 15/1877 | 90/11342 | 0.532236260027207 | 0.999893668345172 | 0.954417503334379 | BRPF3/CREBBP/EP300/JADE3/JADE2/HCFC1/EPC1/KANS | 15 | FALSE | FALSE |
| robust_down | CC | GO:1990204 | oxidoreductase complex | 15/1877 | 90/11342 | 0.532236260027207 | 0.999893668345172 | 0.954417503334379 | ACACB/MT-ND1/RAC1/MT-ND2/HADHA/HADHB/NDUFA | 15 | FALSE | FALSE |
| robust_down | CC | GO:0032838 | plasma membrane bounded cell projection cytoplasm | 24/1877 | 145/11342 | 0.534741524664083 | 0.999893668345172 | 0.954417503334379 | SSNA1/CTSH/EIF4EBP2/BAIAP2/CFAP77/SYBU/PIK3R4 | 24 | FALSE | FALSE |
| robust_down | CC | GO:0000779 | condensed chromosome, centromeric region | 23/1877 | 139/11342 | 0.5361082566762 | 0.999893668345172 | 0.954417503334379 | ZW10/AHCTF1/KANSL1/PPP1CC/ITGB3BP/PSEN1/ACTB | 23 | FALSE | FALSE |
| robust_down | CC | GO:0030125 | clathrin vesicle coat | 5/1877 | 29/11342 | 0.537011254579902 | 0.999893668345172 | 0.954417503334379 | AP2A2/STON1/TBC1D5/EPS15/AP2A1 | 5 | FALSE | FALSE |
| robust_down | CC | GO:0036064 | ciliary basal body | 42/1877 | 255/11342 | 0.540349603219186 | 0.999893668345172 | 0.954417503334379 | CADPS2/TTLL5/EGFR/SSNA1/ADH1B/TEK/PTPN23/CDK5 | 42 | FALSE | FALSE |

| set | ONTOLOGY | ID | Description | GeneRatio | BgRatio | pvalue | p.adjust | qvalue | geneID | Count | contains_NPPA | contains_NPPB |
|---|---|---|---|---|---|---|---|---|---|---|---|---|
| robust_down | CC | GO:0019897 | extrinsic component of plasma membrane | 11/1877 | 66/11342 | 0.541253715132913 | 0.999893668345172 | 0.954417503334379 | JUP/PPP3CA/CDH19/AKAP9/GNAQ/GNB2/GNA11/MCF2 | 11 | FALSE | FALSE |
| robust_down | CC | GO:0031045 | dense core granule | 4/1877 | 23/11342 | 0.542937656123704 | 0.999893668345172 | 0.954417503334379 | DVL1/SYT7/STXBP5/VPS13A | 4 | FALSE | FALSE |
| robust_down | CC | GO:0005796 | Golgi lumen | 9/1877 | 54/11342 | 0.547589392363676 | 0.999893668345172 | 0.954417503334379 | DCN/PRELP/MMP14/NGF/FURIN/F8/PDGFB/PCSK6/FCG | 9 | FALSE | FALSE |
| robust_down | CC | GO:0043204 | perikaryon | 15/1877 | 91/11342 | 0.55078091311012 | 0.999893668345172 | 0.954417503334379 | RACK1/PTPRS/SHTN1/SLC1A1/DBNL/UBXN2A/FMR1/OL | 15 | FALSE | FALSE |
| robust_down | CC | GO:0016282 | eukaryotic 43S preinitiation complex | 3/1877 | 17/11342 | 0.551403113552068 | 0.999893668345172 | 0.954417503334379 | EIF3B/EIF3M/EIF1B | 3 | FALSE | FALSE |
| robust_down | CC | GO:0022627 | cytosolic small ribosomal subunit | 6/1877 | 36/11342 | 0.561878495420391 | 0.999893668345172 | 0.954417503334379 | RACK1/RPS2/RPS5/RPS6/RPS12/RPSA | 6 | FALSE | FALSE |
| robust_down | CC | GO:0043209 | myelin sheath | 6/1877 | 36/11342 | 0.561878495420391 | 0.999893668345172 | 0.954417503334379 | PMP22/PLLP/ANXA2/PLEC/GDI1/TUBB4A | 6 | FALSE | FALSE |
| robust_down | CC | GO:1902562 | H4 histone acetyltransferase complex | 6/1877 | 36/11342 | 0.561878495420391 | 0.999893668345172 | 0.954417503334379 | HCFC1/EPC1/KANSL1/TRRAP/ACTB/PHF20 | 6 | FALSE | FALSE |
| robust_down | CC | GO:0000922 | spindle pole | 24/1877 | 147/11342 | 0.563955143890813 | 0.999893668345172 | 0.954417503334379 | GPSM2/STAG1/ZW10/PKP4/STAG2/CDK5RAP2/TMEM20 | 24 | FALSE | FALSE |
| robust_down | CC | GO:0000939 | inner kinetochore | 2/1877 | 11/11342 | 0.565232947892409 | 0.999893668345172 | 0.954417503334379 | ITGB3BP/CENPQ | 2 | FALSE | FALSE |
| robust_down | CC | GO:0001527 | microfibril | 2/1877 | 11/11342 | 0.565232947892409 | 0.999893668345172 | 0.954417503334379 | MFAP5/FBN1 | 2 | FALSE | FALSE |
| robust_down | CC | GO:0030877 | beta-catenin destruction complex | 2/1877 | 11/11342 | 0.565232947892409 | 0.999893668345172 | 0.954417503334379 | CTNNBIP1/GSK3A | 2 | FALSE | FALSE |
| robust_down | CC | GO:0043527 | tRNA methyltransferase complex | 2/1877 | 11/11342 | 0.565232947892409 | 0.999893668345172 | 0.954417503334379 | TRMT61A/METTL1 | 2 | FALSE | FALSE |
| robust_down | CC | GO:0071006 | U2-type catalytic step 1 spliceosome | 2/1877 | 11/11342 | 0.565232947892409 | 0.999893668345172 | 0.954417503334379 | PRPF8/SNRNP200 | 2 | FALSE | FALSE |
| robust_down | CC | GO:0071012 | catalytic step 1 spliceosome | 2/1877 | 11/11342 | 0.565232947892409 | 0.999893668345172 | 0.954417503334379 | PRPF8/SNRNP200 | 2 | FALSE | FALSE |
| robust_down | CC | GO:0106068 | SUMO ligase complex | 2/1877 | 11/11342 | 0.565232947892409 | 0.999893668345172 | 0.954417503334379 | NSMCE2/RANGAP1 | 2 | FALSE | FALSE |
| robust_down | CC | GO:0140445 | chromosome, telomeric repeat region | 2/1877 | 11/11342 | 0.565232947892409 | 0.999893668345172 | 0.954417503334379 | RIF1/XRCC5 | 2 | FALSE | FALSE |
| robust_down | CC | GO:0000502 | proteasome complex | 10/1877 | 61/11342 | 0.566681398770912 | 0.999893668345172 | 0.954417503334379 | PSMA7/PSMA3/ADRM1/PSMC5/PSMC3/PSMD7/PSMD1 | 10 | FALSE | FALSE |
| robust_down | CC | GO:0000776 | kinetochore | 21/1877 | 129/11342 | 0.57017121158079 | 0.999893668345172 | 0.954417503334379 | ZW10/AHCTF1/KANSL1/PPP1CC/ITGB3BP/PSEN1/ACTB | 21 | FALSE | FALSE |
| robust_down | CC | GO:0015030 | Cajal body | 9/1877 | 55/11342 | 0.571197916857368 | 0.999893668345172 | 0.954417503334379 | HNRNPA2B1/SART1/CDK2/FMR1/ZPR1/ICE1/NPAT/ELL/[illegible] | 9 | FALSE | FALSE |
| robust_down | CC | GO:0035869 | ciliary transition zone | 9/1877 | 55/11342 | 0.571197916857368 | 0.999893668345172 | 0.954417503334379 | WDR19/MYO7A/TOPORS/IFT122/UNC119B/IFT140/PCM | 9 | FALSE | FALSE |
| robust_down | CC | GO:0030662 | coated vesicle membrane | 25/1877 | 154/11342 | 0.576224122585257 | 0.999893668345172 | 0.954417503334379 | SREBF1/EGFR/STX5/ATP6V0A1/APOB/AP2A2/DENND1A/ | 25 | FALSE | FALSE |
| robust_down | CC | GO:0031093 | platelet alpha granule lumen | 8/1877 | 49/11342 | 0.576457922691387 | 0.999893668345172 | 0.954417503334379 | SERPING1/MMRN1/SRGN/F8/VWF/PDGFB/TIMP1/ACTN | 8 | FALSE | FALSE |
| robust_down | CC | GO:0034707 | chloride channel complex | 4/1877 | 24/11342 | 0.5786155354913 | 0.999893668345172 | 0.954417503334379 | CLCN7/CLCC1/BEST1/TTYH3 | 4 | FALSE | FALSE |
| robust_down | CC | GO:0036019 | endolysosome | 4/1877 | 24/11342 | 0.5786155354913 | 0.999893668345172 | 0.954417503334379 | AP2A2/PRKCD/LDLR/AP2A1 | 4 | FALSE | FALSE |
| robust_down | CC | GO:0043025 | neuronal cell body | 50/1877 | 308/11342 | 0.584342311152332 | 0.999893668345172 | 0.954417503334379 | GFRA1/NEGR1/ZNF385A/RACK1/APOB/PTPRS/LPAR1/AK | 50 | FALSE | FALSE |
| robust_down | CC | GO:0044297 | cell body | 58/1877 | 357/11342 | 0.584815070836539 | 0.999893668345172 | 0.954417503334379 | GFRA1/NEGR1/ZNF385A/RACK1/PTPN13/APOB/PTPRS/L | 58 | FALSE | FALSE |
| robust_down | CC | GO:0034703 | cation channel complex | 15/1877 | 93/11342 | 0.587071845854562 | 0.999893668345172 | 0.954417503334379 | KCNIP2/CACNA1H/SCN3A/KCNJ11/AKAP9/PKD2/KCNAB[illegible] | 15 | FALSE | FALSE |
| robust_down | CC | GO:0070160 | tight junction | 15/1877 | 93/11342 | 0.587071845854562 | 0.999893668345172 | 0.954417503334379 | PMP22/WNK3/EPHA2/DLG3/PARD3/ACTB/CLDND1/UBN | 15 | FALSE | FALSE |
| robust_down | CC | GO:0098839 | postsynaptic density membrane | 10/1877 | 62/11342 | 0.588680589134781 | 0.999893668345172 | 0.954417503334379 | CLSTN2/PTPRS/DAGLA/NEO1/AKAP9/ADCY1/SIGMAR1/[illegible] | 10 | FALSE | FALSE |
| robust_down | CC | GO:0005680 | anaphase-promoting complex | 3/1877 | 18/11342 | 0.592298488126875 | 0.999893668345172 | 0.954417503334379 | ANAPC5/MAD2L2/ANAPC1 | 3 | FALSE | FALSE |
| robust_down | CC | GO:0070993 | cytosolic translation preinitiation complex | 3/1877 | 18/11342 | 0.592298488126875 | 0.999893668345172 | 0.954417503334379 | EIF3B/EIF3M/EIF1B | 3 | FALSE | FALSE |
| robust_down | CC | GO:0048786 | presynaptic active zone | 8/1877 | 50/11342 | 0.600736171040751 | 0.999893668345172 | 0.954417503334379 | UNC13B/NAPA/SYN1/ARHGAP44/NECTIN1/KCNJ8/PPFIA | 8 | FALSE | FALSE |
| robust_down | CC | GO:0010494 | cytoplasmic stress granule | 13/1877 | 82/11342 | 0.613642831460659 | 0.999893668345172 | 0.954417503334379 | MCRIP2/EIF3B/YTHDF1/FXR2/HNRNPK/ZFP36/FMR1/PA | 13 | FALSE | FALSE |
| robust_down | CC | GO:0035861 | site of double-strand break | 13/1877 | 82/11342 | 0.613642831460659 | 0.999893668345172 | 0.954417503334379 | RBBP8/EPC1/RIF1/RNF169/RFWD3/MAD2L2/MDC1/RNF | 13 | FALSE | FALSE |
| robust_down | CC | GO:0044853 | plasma membrane raft | 13/1877 | 82/11342 | 0.613642831460659 | 0.999893668345172 | 0.954417503334379 | IRS1/PTCH1/TGFBR2/TFPI/EHD2/FLOT2/EZR/CORO1C/ | 13 | FALSE | FALSE |
| robust_down | CC | GO:0022626 | cytosolic ribosome | 17/1877 | 107/11342 | 0.61378699731166 | 0.999893668345172 | 0.954417503334379 | RACK1/RPS2/RPS5/RPL3/RPL5/RPLP0/APOD/RPLP0P6/R[illegible] | 17 | FALSE | FALSE |
| robust_down | CC | GO:0030897 | HOPS complex | 2/1877 | 12/11342 | 0.614605187210471 | 0.999893668345172 | 0.954417503334379 | AKTIP/STX17 | 2 | FALSE | FALSE |
| robust_down | CC | GO:0032009 | early phagosome | 2/1877 | 12/11342 | 0.614605187210471 | 0.999893668345172 | 0.954417503334379 | SYT7/PLA2G5 | 2 | FALSE | FALSE |
| robust_down | CC | GO:0033162 | melanosome membrane | 2/1877 | 12/11342 | 0.614605187210471 | 0.999893668345172 | 0.954417503334379 | RAB32/GPNMB | 2 | FALSE | FALSE |
| robust_down | CC | GO:0044305 | calyx of Held | 2/1877 | 12/11342 | 0.614605187210471 | 0.999893668345172 | 0.954417503334379 | ACTB/GIT1 | 2 | FALSE | FALSE |
| robust_down | CC | GO:0045009 | chitosome | 2/1877 | 12/11342 | 0.614605187210471 | 0.999893668345172 | 0.954417503334379 | RAB32/GPNMB | 2 | FALSE | FALSE |
| robust_down | CC | GO:0071682 | endocytic vesicle lumen | 2/1877 | 12/11342 | 0.614605187210471 | 0.999893668345172 | 0.954417503334379 | APOB/HGS | 2 | FALSE | FALSE |
| robust_down | CC | GO:0090741 | pigment granule membrane | 2/1877 | 12/11342 | 0.614605187210471 | 0.999893668345172 | 0.954417503334379 | RAB32/GPNMB | 2 | FALSE | FALSE |
| robust_down | CC | GO:0097504 | Gemini of Cajal bodies | 2/1877 | 12/11342 | 0.614605187210471 | 0.999893668345172 | 0.954417503334379 | ZPR1/NPAT | 2 | FALSE | FALSE |
| robust_down | CC | GO:0098688 | parallel fiber to Purkinje cell synapse | 2/1877 | 12/11342 | 0.614605187210471 | 0.999893668345172 | 0.954417503334379 | CADPS2/CBLN1 | 2 | FALSE | FALSE |
| robust_down | CC | GO:0008021 | synaptic vesicle | 24/1877 | 151/11342 | 0.620384300973562 | 0.999893668345172 | 0.954417503334379 | ATP6V0A1/PTPRS/UNC13B/SYN2/SYN1/RAC1/SYT7/STO | 24 | FALSE | FALSE |
| robust_down | CC | GO:0071011 | precatalytic spliceosome | 8/1877 | 51/11342 | 0.624294106088002 | 0.999893668345172 | 0.954417503334379 | PRPF8/SNRNP200/SART1/SF3B2/PHF5A/SF3B1/IK/PRPF | 8 | FALSE | FALSE |
| robust_down | CC | GO:1904115 | axon cytoplasm | 8/1877 | 51/11342 | 0.624294106088002 | 0.999893668345172 | 0.954417503334379 | SYBU/AP3S2/ARL8A/KIF5C/ZC3H14/RANGAP1/NDEL1/D | 8 | FALSE | FALSE |
| robust_down | CC | GO:0005930 | axoneme | 11/1877 | 70/11342 | 0.624561834747568 | 0.999893668345172 | 0.954417503334379 | SSNA1/CTSH/CFAP77/PIK3R4/BBS7/TUBB4A/IFT140/C | 11 | FALSE | FALSE |
| robust_down | CC | GO:0034451 | centriolar satellite | 18/1877 | 114/11342 | 0.625893780832775 | 0.999893668345172 | 0.954417503334379 | RASSF7/KEAP1/PTPN23/SLC1A5/BBS7/RPP25/PCNT/RAB | 18 | FALSE | FALSE |
| robust_down | CC | GO:1905369 | endopeptidase complex | 14/1877 | 89/11342 | 0.62681786182335 | 0.999893668345172 | 0.954417503334379 | PSMA7/THBD/PSMA3/ADRM1/CFH/PSMC5/PSMC3/PSM | 14 | FALSE | FALSE |
| robust_down | CC | GO:0030140 | trans-Golgi network transport vesicle | 5/1877 | 32/11342 | 0.629507744413438 | 0.999893668345172 | 0.954417503334379 | IGF2R/RAB8B/FURIN/RAB8A/AP2A1 | 5 | FALSE | FALSE |
| robust_down | CC | GO:0140534 | endoplasmic reticulum protein-containing complex | 17/1877 | 108/11342 | 0.629943763111657 | 0.999893668345172 | 0.954417503334379 | SEC63/ZW10/UFD1/PIGH/UBXN1/RNF125/FAM8A1/HM | 17 | FALSE | FALSE |
| robust_down | CC | GO:0000178 | exosome (RNase complex) | 3/1877 | 19/11342 | 0.630692072633094 | 0.999893668345172 | 0.954417503334379 | WDR74/EXOSC6/GTPBP1 | 3 | FALSE | FALSE |
| robust_down | CC | GO:0005776 | autophagosome | 16/1877 | 102/11342 | 0.634317805667627 | 0.999893668345172 | 0.954417503334379 | AUP1/TBC1D25/TBC1D12/WDR81/PIP4K2C/ULK1/PIK3R | 16 | FALSE | FALSE |
| robust_down | CC | GO:0099568 | cytoplasmic region | 26/1877 | 165/11342 | 0.641011894958055 | 0.999893668345172 | 0.954417503334379 | GPSM2/SSNA1/CTSH/EIF4EBP2/BAIAP2/CFAP77/SYBU/ | 26 | FALSE | FALSE |
| robust_down | CC | GO:0005782 | peroxisomal matrix | 6/1877 | 39/11342 | 0.644149103836132 | 0.999893668345172 | 0.954417503334379 | HSD17B4/LONP2/CAT/HACL1/MLYCD/ACOX1 | 6 | FALSE | FALSE |
| robust_down | CC | GO:0005882 | intermediate filament | 6/1877 | 39/11342 | 0.644149103836132 | 0.999893668345172 | 0.954417503334379 | JUP/PPL/KRT8/PLEC/TLK2/DSP | 6 | FALSE | FALSE |
| robust_down | CC | GO:0031907 | microbody lumen | 6/1877 | 39/11342 | 0.644149103836132 | 0.999893668345172 | 0.954417503334379 | HSD17B4/LONP2/CAT/HACL1/MLYCD/ACOX1 | 6 | FALSE | FALSE |
| robust_down | CC | GO:0097014 | ciliary plasm | 11/1877 | 71/11342 | 0.644153063574014 | 0.999893668345172 | 0.954417503334379 | SSNA1/CTSH/CFAP77/PIK3R4/BBS7/TUBB4A/IFT140/C | 11 | FALSE | FALSE |
| robust_down | CC | GO:0005721 | pericentric heterochromatin | 4/1877 | 26/11342 | 0.644909997824323 | 0.999893668345172 | 0.954417503334379 | SNAI1/CHRAC1/BAZ1B/NCAPD3 | 4 | FALSE | FALSE |

| set | ONTOLOGY | ID | Description | GeneRatio | BgRatio | pvalue | p.adjust | qvalue | geneID | Count | contains_NPPA | contains_NPPB |
| --- | --- | --- | --- | --- | --- | --- | --- | --- | --- | --- | --- | --- |
| robust_down | CC | GO:0097386 | glial cell projection | 4/1877 | 26/11342 | 0.644909997824323 | 0.999893668345172 | 0.954417503334379 | GLUL/SLC1A1/FMR1/ADGRG1 | 4 | FALSE | FALSE |
| robust_down | CC | GO:0022625 | cytosolic large ribosomal subunit | 8/1877 | 52/11342 | 0.647079965430469 | 0.999893668345172 | 0.954417503334379 | RPL3/RPL5/RPLP0/RPLP0P6/RPL18A/RPL4/RPL12/RPL7L | 8 | FALSE | FALSE |
| robust_down | CC | GO:0044291 | cell-cell contact zone | 10/1877 | 65/11342 | 0.651364524642989 | 0.999893668345172 | 0.954417503334379 | JUP/PKP4/AHNAK/ATP2A2/FLOT2/DSG2/NECTIN1/NECT | 10 | FALSE | FALSE |
| robust_down | CC | GO:0061695 | transferase complex, transferring phosphorus-containin | 39/1877 | 247/11342 | 0.653858604453065 | 0.999893668345172 | 0.954417503334379 | IRS1/CDK13/POLE/TAF11/POLA1/PRKAB1/ULK1/TGFBR | 39 | FALSE | FALSE |
| robust_down | CC | GO:1902493 | acetyltransferase complex | 15/1877 | 97/11342 | 0.655640952050133 | 0.999893668345172 | 0.954417503334379 | BRPF3/CREBBP/EP300/JADE3/JADE2/HCFC1/EPC1/KANS | 15 | FALSE | FALSE |
| robust_down | CC | GO:0000421 | autophagosome membrane | 7/1877 | 46/11342 | 0.657204640875017 | 0.999893668345172 | 0.954417503334379 | WDR81/ULK1/CALCOCO2/PRKD1/CHMP3/ATP6AP2/STX | 7 | FALSE | FALSE |
| robust_down | CC | GO:0000786 | nucleosome | 5/1877 | 33/11342 | 0.657712370176872 | 0.999893668345172 | 0.954417503334379 | EPC1/SHPRH/TRRAP/ACTB/GLYR1 | 5 | FALSE | FALSE |
| robust_down | CC | GO:1904724 | tertiary granule lumen | 5/1877 | 33/11342 | 0.657712370176872 | 0.999893668345172 | 0.954417503334379 | CYFIP1/CTSH/CST3/GGH/DBNL | 5 | FALSE | FALSE |
| robust_down | CC | GO:0005942 | phosphatidylinositol 3-kinase complex | 2/1877 | 13/11342 | 0.659552425219195 | 0.999893668345172 | 0.954417503334379 | PIK3R4/PIK3CB | 2 | FALSE | FALSE |
| robust_down | CC | GO:0044615 | nuclear pore nuclear basket | 2/1877 | 13/11342 | 0.659552425219195 | 0.999893668345172 | 0.954417503334379 | NUP153/MCM3AP | 2 | FALSE | FALSE |
| robust_down | CC | GO:0140288 | GBAF complex | 2/1877 | 13/11342 | 0.659552425219195 | 0.999893668345172 | 0.954417503334379 | ACTB/BICRAL | 2 | FALSE | FALSE |
| robust_down | CC | GO:1990229 | iron-sulfur cluster assembly complex | 2/1877 | 13/11342 | 0.659552425219195 | 0.999893668345172 | 0.954417503334379 | ISCA1/LYRM4 | 2 | FALSE | FALSE |
| robust_down | CC | GO:0030658 | transport vesicle membrane | 27/1877 | 173/11342 | 0.663018943328121 | 0.999893668345172 | 0.954417503334379 | SREBF1/STX5/ATP6V0A1/PTPRS/RPH3AL/MCFD2/UNC13 | 27 | FALSE | FALSE |
| robust_down | CC | GO:0070382 | exocytic vesicle | 25/1877 | 161/11342 | 0.669749606294656 | 0.999893668345172 | 0.954417503334379 | ATP6V0A1/PTPRS/UNC13B/SYN2/SYN1/RAC1/SYT7/STO | 25 | FALSE | FALSE |
| robust_down | CC | GO:0001669 | acrosomal vesicle | 10/1877 | 66/11342 | 0.67102716919836 | 0.999893668345172 | 0.954417503334379 | CTSH/ADAM15/SERPINA5/FLOT2/TCP1/PLA1A/VPS13B/ | 10 | FALSE | FALSE |
| robust_down | CC | GO:0005881 | cytoplasmic microtubule | 10/1877 | 66/11342 | 0.67102716919836 | 0.999893668345172 | 0.954417503334379 | TPT1/CFAP77/SYBU/BCL10/TUBA1C/SRPRB/TUBG1/TM | 10 | FALSE | FALSE |
| robust_down | CC | GO:0016514 | SWI/SNF complex | 4/1877 | 27/11342 | 0.675348817345301 | 0.999893668345172 | 0.954417503334379 | ACTB/SMARCD2/ARID1B/BICRAL | 4 | FALSE | FALSE |
| robust_down | CC | GO:1902911 | protein kinase complex | 20/1877 | 130/11342 | 0.676344073614037 | 0.999893668345172 | 0.954417503334379 | IRS1/CDK13/PRKAB1/ULK1/TGFBR2/CCNC/CDK2/CSNK | 20 | FALSE | FALSE |
| robust_down | CC | GO:0035580 | specific granule lumen | 5/1877 | 34/11342 | 0.684494556960894 | 0.999893668345172 | 0.954417503334379 | CYFIP1/JUP/GGH/NEU1/PDXK | 5 | FALSE | FALSE |
| robust_down | CC | GO:0034708 | methyltransferase complex | 15/1877 | 99/11342 | 0.687542558549743 | 0.999893668345172 | 0.954417503334379 | KDM1A/SETD1A/HCFC1/TRMT61A/KANSL1/RBBP5/SIRT | 15 | FALSE | FALSE |
| robust_down | CC | GO:0005777 | peroxisome | 17/1877 | 112/11342 | 0.691094511780133 | 0.999893668345172 | 0.954417503334379 | HSD17B4/ACSL1/SZT2/MARF1/MGST1/TMEM135/SYT7 | 17 | FALSE | FALSE |
| robust_down | CC | GO:0042579 | microbody | 17/1877 | 112/11342 | 0.691094511780133 | 0.999893668345172 | 0.954417503334379 | HSD17B4/ACSL1/SZT2/MARF1/MGST1/TMEM135/SYT7 | 17 | FALSE | FALSE |
| robust_down | CC | GO:1904813 | ficolin-1-rich granule lumen | 17/1877 | 112/11342 | 0.691094511780133 | 0.999893668345172 | 0.954417503334379 | GSN/CDK13/JUP/CTSH/CST3/KCMF1/PYGL/DBNL/PSMC3 | 17 | FALSE | FALSE |
| robust_down | CC | GO:0099513 | polymeric cytoskeletal fiber | 72/1877 | 457/11342 | 0.698816026255729 | 0.999893668345172 | 0.954417503334379 | TCP11L1/TTLL5/SPRY2/JUP/ZW10/CTSH/TEK/MYO9B/K | 72 | FALSE | FALSE |
| robust_down | CC | GO:0031312 | extrinsic component of organelle membrane | 3/1877 | 21/11342 | 0.699702521878184 | 0.999893668345172 | 0.954417503334379 | SYN1/COQ8A/STXBP5 | 3 | FALSE | FALSE |
| robust_down | CC | GO:0070822 | Sin3-type complex | 3/1877 | 21/11342 | 0.699702521878184 | 0.999893668345172 | 0.954417503334379 | ING1/SAP30/BRMS1 | 3 | FALSE | FALSE |
| robust_down | CC | GO:0000177 | cytoplasmic exosome (RNase complex) | 2/1877 | 14/11342 | 0.700186384128103 | 0.999893668345172 | 0.954417503334379 | EXOSC6/GTPBP1 | 2 | FALSE | FALSE |
| robust_down | CC | GO:0005879 | axonemal microtubule | 2/1877 | 14/11342 | 0.700186384128103 | 0.999893668345172 | 0.954417503334379 | CFAP77/TUBB4B | 2 | FALSE | FALSE |
| robust_down | CC | GO:0016586 | RSC-type complex | 2/1877 | 14/11342 | 0.700186384128103 | 0.999893668345172 | 0.954417503334379 | ACTB/SMARCD2 | 2 | FALSE | FALSE |
| robust_down | CC | GO:0031143 | pseudopodium | 2/1877 | 14/11342 | 0.700186384128103 | 0.999893668345172 | 0.954417503334379 | RAF1/ACTN4 | 2 | FALSE | FALSE |
| robust_down | CC | GO:0071564 | npBAF complex | 2/1877 | 14/11342 | 0.700186384128103 | 0.999893668345172 | 0.954417503334379 | ACTB/ARID1B | 2 | FALSE | FALSE |
| robust_down | CC | GO:0071565 | nBAF complex | 2/1877 | 14/11342 | 0.700186384128103 | 0.999893668345172 | 0.954417503334379 | ACTB/ARID1B | 2 | FALSE | FALSE |
| robust_down | CC | GO:0005923 | bicellular tight junction | 13/1877 | 87/11342 | 0.700733996627102 | 0.999893668345172 | 0.954417503334379 | PMP22/WNK3/DLG3/PARD3/CLDND1/UBN1/MTDH/ASH | 13 | FALSE | FALSE |
| robust_down | CC | GO:0071782 | endoplasmic reticulum tubular network | 4/1877 | 28/11342 | 0.703924049396271 | 0.999893668345172 | 0.954417503334379 | ATL3/PARP6/TMEM201/OSBPL8 | 4 | FALSE | FALSE |
| robust_down | CC | GO:0000932 | P-body | 12/1877 | 81/11342 | 0.708292097811431 | 0.999893668345172 | 0.954417503334379 | SYNE1/UBAP2/DIS3L2/YTHDF1/SAMD4B/ZC3H12A/EDC4 | 12 | FALSE | FALSE |
| robust_down | CC | GO:0015935 | small ribosomal subunit | 10/1877 | 68/11342 | 0.708336427365938 | 0.999893668345172 | 0.954417503334379 | RACK1/RPS2/RPS5/NPM1/MRPS5/MRPS25/RPS6/RPS12 | 10 | FALSE | FALSE |
| robust_down | CC | GO:0030672 | synaptic vesicle membrane | 13/1877 | 88/11342 | 0.716636632078014 | 0.999893668345172 | 0.954417503334379 | ATP6V0A1/PTPRS/UNC13B/SYN2/SYN1/RAC1/SYT7/SYN | 13 | FALSE | FALSE |
| robust_down | CC | GO:0099501 | exocytic vesicle membrane | 13/1877 | 88/11342 | 0.716636632078014 | 0.999893668345172 | 0.954417503334379 | ATP6V0A1/PTPRS/UNC13B/SYN2/SYN1/RAC1/SYT7/SYN | 13 | FALSE | FALSE |
| robust_down | CC | GO:0030027 | lamellipodium | 27/1877 | 178/11342 | 0.721353724492035 | 0.999893668345172 | 0.954417503334379 | GSN/WASF2/PTPN13/CYFIP1/MYO9B/BAIAP2/SHTN1/RA | 27 | FALSE | FALSE |
| robust_down | CC | GO:0098978 | glutamatergic synapse | 66/1877 | 423/11342 | 0.722907615262427 | 0.999893668345172 | 0.954417503334379 | CADPS2/CLSTN2/RELA/EPS8/PLXNB1/PTPRS/LPAR1/LA | 66 | FALSE | FALSE |
| robust_down | CC | GO:0030133 | transport vesicle | 49/1877 | 317/11342 | 0.724676345998627 | 0.999893668345172 | 0.954417503334379 | SREBF1/STX5/ATP6V0A1/PTPRS/CNST/RPH3AL/GALNT15 | 49 | FALSE | FALSE |
| robust_down | CC | GO:0031332 | RNAi effector complex | 3/1877 | 22/11342 | 0.730324745614593 | 0.999893668345172 | 0.954417503334379 | SND1/DHX9/PRKRA | 3 | FALSE | FALSE |
| robust_down | CC | GO:0032585 | multivesicular body membrane | 3/1877 | 22/11342 | 0.730324745614593 | 0.999893668345172 | 0.954417503334379 | HGS/CD63/CHMP3 | 3 | FALSE | FALSE |
| robust_down | CC | GO:0005669 | transcription factor TFIID complex | 4/1877 | 29/11342 | 0.73063009656689 | 0.999893668345172 | 0.954417503334379 | TAF11/TCEA1/TAF4B/TAF8 | 4 | FALSE | FALSE |
| robust_down | CC | GO:0032588 | trans-Golgi network membrane | 13/1877 | 89/11342 | 0.73200036909526 | 0.999893668345172 | 0.954417503334379 | IGF2R/ARFIP2/SYS1/VPS53/RAB8A/RAB11A/CD2AP/CO | 13 | FALSE | FALSE |
| robust_down | CC | GO:0043202 | lysosomal lumen | 11/1877 | 76/11342 | 0.733203366568372 | 0.999893668345172 | 0.954417503334379 | DCN/PRELP/APOB/PDGFRB/GLA/MAN2B1/TCN2/NAGLU | 11 | FALSE | FALSE |
| robust_down | CC | GO:0032421 | stereocilium bundle | 5/1877 | 36/11342 | 0.733684836382989 | 0.999893668345172 | 0.954417503334379 | EPS8/MYO7A/SLC4A7/RAC1/TRIOBP | 5 | FALSE | FALSE |
| robust_down | CC | GO:0098576 | lumenal side of membrane | 5/1877 | 36/11342 | 0.733684836382989 | 0.999893668345172 | 0.954417503334379 | ALG12/HM13/PKD2/ALG8/BCAP31 | 5 | FALSE | FALSE |
| robust_down | CC | GO:0000176 | nuclear exosome (RNase complex) | 2/1877 | 15/11342 | 0.736702976030556 | 0.999893668345172 | 0.954417503334379 | WDR74/EXOSC6 | 2 | FALSE | FALSE |
| robust_down | CC | GO:0000795 | synaptonemal complex | 2/1877 | 15/11342 | 0.736702976030556 | 0.999893668345172 | 0.954417503334379 | SYN1/SMC3 | 2 | FALSE | FALSE |
| robust_down | CC | GO:0005852 | eukaryotic translation initiation factor 3 complex | 2/1877 | 15/11342 | 0.736702976030556 | 0.999893668345172 | 0.954417503334379 | EIF3B/EIF3M | 2 | FALSE | FALSE |
| robust_down | CC | GO:0016342 | catenin complex | 2/1877 | 15/11342 | 0.736702976030556 | 0.999893668345172 | 0.954417503334379 | JUP/CDH19 | 2 | FALSE | FALSE |
| robust_down | CC | GO:0031011 | Ino80 complex | 2/1877 | 15/11342 | 0.736702976030556 | 0.999893668345172 | 0.954417503334379 | YY1AP1/INO80 | 2 | FALSE | FALSE |
| robust_down | CC | GO:0043034 | costamere | 2/1877 | 15/11342 | 0.736702976030556 | 0.999893668345172 | 0.954417503334379 | AHNAK/PLEC | 2 | FALSE | FALSE |
| robust_down | CC | GO:0090665 | glycoprotein complex | 2/1877 | 15/11342 | 0.736702976030556 | 0.999893668345172 | 0.954417503334379 | FLNA/UTRN | 2 | FALSE | FALSE |
| robust_down | CC | GO:0099086 | synaptonemal structure | 2/1877 | 15/11342 | 0.736702976030556 | 0.999893668345172 | 0.954417503334379 | SYN1/SMC3 | 2 | FALSE | FALSE |
| robust_down | CC | GO:0044304 | main axon | 6/1877 | 43/11342 | 0.738024353199585 | 0.999893668345172 | 0.954417503334379 | DAGLA/EPB41L3/PARD3/KCNAB2/TUBB4A/SPTBN1 | 6 | FALSE | FALSE |
| robust_down | CC | GO:0090734 | site of DNA damage | 16/1877 | 109/11342 | 0.739193735254553 | 0.999893668345172 | 0.954417503334379 | RBBP8/EPC1/RIF1/RNF169/XRCC5/RFWD3/MAD2L2/MD | 16 | FALSE | FALSE |
| robust_down | CC | GO:0071005 | U2-type precatalytic spliceosome | 7/1877 | 50/11342 | 0.742990824812705 | 0.999893668345172 | 0.954417503334379 | PRPF8/SNRNP200/SART1/SF3B2/PHF5A/SF3B1/IK | 7 | FALSE | FALSE |
| robust_down | CC | GO:0005802 | trans-Golgi network | 32/1877 | 212/11342 | 0.744533455594708 | 0.999893668345172 | 0.954417503334379 | SMPD4/SLC9A7/CNST/STX8/IGF2R/RAC1/PLPP3/ARFIP | 32 | FALSE | FALSE |
| robust_down | CC | GO:0043679 | axon terminus | 8/1877 | 57/11342 | 0.748252959478198 | 0.999893668345172 | 0.954417503334379 | UNC13B/SLC1A1/TPBG/ACTB/FMR1/GOT1/ELK1/GIT1 | 8 | FALSE | FALSE |
| robust_down | CC | GO:0005901 | caveola | 9/1877 | 64/11342 | 0.753631004534698 | 0.999893668345172 | 0.954417503334379 | IRS1/PTCH1/TGFBR2/TFPI/EHD2/FLOT2/CORO1C/SMPD | 9 | FALSE | FALSE |

| set | ONTOLOGY | ID | Description | GeneRatio | BgRatio | pvalue | p.adjust | qvalue | geneID | Count | contains_NPPA | contains_NPPB |
|---|---|---|---|---|---|---|---|---|---|---|---|---|
| robust_down | CC | GO:0001772 | immunological synapse | 4/1877 | 30/11342 | 0.755485937952323 | 0.999893668345172 | 0.954417503334379 | ICAM1/BCL10/EZR/ARHGDIA | 4 | FALSE | FALSE |
| robust_down | CC | GO:0080008 | Cul4-RING E3 ubiquitin ligase complex | 4/1877 | 30/11342 | 0.755485937952323 | 0.999893668345172 | 0.954417503334379 | WDTC1/FBXW5/DCAF12/CUL4B | 4 | FALSE | FALSE |
| robust_down | CC | GO:0097546 | ciliary base | 4/1877 | 30/11342 | 0.755485937952323 | 0.999893668345172 | 0.954417503334379 | RAB8A/NPHP4/CFAP36/PRKAR2A | 4 | FALSE | FALSE |
| robust_down | CC | GO:0000803 | sex chromosome | 3/1877 | 23/11342 | 0.758432809038226 | 0.999893668345172 | 0.954417503334379 | BIRC2/CDK2/HNRNPU | 3 | FALSE | FALSE |
| robust_down | CC | GO:0005767 | secondary lysosome | 3/1877 | 23/11342 | 0.758432809038226 | 0.999893668345172 | 0.954417503334379 | STX17/MPEG1/PLA2G5 | 3 | FALSE | FALSE |
| robust_down | CC | GO:0035267 | NuA4 histone acetyltransferase complex | 3/1877 | 23/11342 | 0.758432809038226 | 0.999893668345172 | 0.954417503334379 | EPC1/TRRAP/ACTB | 3 | FALSE | FALSE |
| robust_down | CC | GO:0043189 | H4/H2A histone acetyltransferase complex | 3/1877 | 23/11342 | 0.758432809038226 | 0.999893668345172 | 0.954417503334379 | EPC1/TRRAP/ACTB | 3 | FALSE | FALSE |
| robust_down | CC | GO:0036126 | sperm flagellum | 10/1877 | 71/11342 | 0.759022548282573 | 0.999893668345172 | 0.954417503334379 | CTSH/CFAP77/HVCN1/VPS13A/AK2/ATP1A1/AK1/SLC9B | 10 | FALSE | FALSE |
| robust_down | CC | GO:0005744 | TIM23 mitochondrial import inner membrane translocas | 2/1877 | 16/11342 | 0.7693514039331 | 0.999893668345172 | 0.954417503334379 | TIMM50/HSPA9 | 2 | FALSE | FALSE |
| robust_down | CC | GO:0030127 | COPII vesicle coat | 2/1877 | 16/11342 | 0.7693514039331 | 0.999893668345172 | 0.954417503334379 | SEC24C/SEC23B | 2 | FALSE | FALSE |
| robust_down | CC | GO:0033290 | eukaryotic 48S preinitiation complex | 2/1877 | 16/11342 | 0.7693514039331 | 0.999893668345172 | 0.954417503334379 | EIF3B/EIF3M | 2 | FALSE | FALSE |
| robust_down | CC | GO:0045240 | alpha-ketoacid dehydrogenase complex | 2/1877 | 16/11342 | 0.7693514039331 | 0.999893668345172 | 0.954417503334379 | BCKDHB/OGDH | 2 | FALSE | FALSE |
| robust_down | CC | GO:0090443 | FAR/SIN/STRIPAK complex | 2/1877 | 16/11342 | 0.7693514039331 | 0.999893668345172 | 0.954417503334379 | STK24/STRN4 | 2 | FALSE | FALSE |
| robust_down | CC | GO:0150005 | enzyme activator complex | 2/1877 | 16/11342 | 0.7693514039331 | 0.999893668345172 | 0.954417503334379 | BMP2/FNIP2 | 2 | FALSE | FALSE |
| robust_down | CC | GO:0045171 | intercellular bridge | 9/1877 | 65/11342 | 0.770066688803008 | 0.999893668345172 | 0.954417503334379 | NUPR1/AOX1/PIK3R4/ESRRA/DNAJC8/TUBB4A/SETX/TU | 9 | FALSE | FALSE |
| robust_down | CC | GO:1902554 | serine/threonine protein kinase complex | 17/1877 | 118/11342 | 0.770976627394734 | 0.999893668345172 | 0.954417503334379 | CDK13/ULK1/TGFBR2/CCNC/CDK2/CSNK2A3/TBC1D5/P | 17 | FALSE | FALSE |
| robust_down | CC | GO:0030315 | T-tubule | 5/1877 | 38/11342 | 0.777040967765494 | 0.999893668345172 | 0.954417503334379 | KCNJ11/AHNAK/KCNJ12/AHNAK2/ATP1A1 | 5 | FALSE | FALSE |
| robust_down | CC | GO:0005871 | kinesin complex | 4/1877 | 31/11342 | 0.778530717030304 | 0.999893668345172 | 0.954417503334379 | KIF16B/KIF5C/KLC2/NDEL1 | 4 | FALSE | FALSE |
| robust_down | CC | GO:1902555 | endoribonuclease complex | 4/1877 | 31/11342 | 0.778530717030304 | 0.999893668345172 | 0.954417503334379 | TSEN2/RPP25/DHX9/PRKRA | 4 | FALSE | FALSE |
| robust_down | CC | GO:0055029 | nuclear DNA-directed RNA polymerase complex | 12/1877 | 86/11342 | 0.783466807018163 | 0.999893668345172 | 0.954417503334379 | TAF11/POLA1/TRRAP/PRIM2/POLR3C/TCEA1/POLR3B/P | 12 | FALSE | FALSE |
| robust_down | CC | GO:1905354 | exoribonuclease complex | 3/1877 | 24/11342 | 0.784120990973501 | 0.999893668345172 | 0.954417503334379 | WDR74/EXOSC6/GTPBP1 | 3 | FALSE | FALSE |
| robust_down | CC | GO:0097525 | spliceosomal snRNP complex | 9/1877 | 66/11342 | 0.785704507687953 | 0.999893668345172 | 0.954417503334379 | PRPF8/SNRNP200/SART1/SF3B2/PHF5A/SF3B1/DDX23/T | 9 | FALSE | FALSE |
| robust_down | CC | GO:0072686 | mitotic spindle | 21/1877 | 146/11342 | 0.791850698321056 | 0.999893668345172 | 0.954417503334379 | GPSM2/STAG1/PKP4/TPPP/ARHGAP6/STAG2/CDK5RAP2 | 21 | FALSE | FALSE |
| robust_down | CC | GO:0005742 | mitochondrial outer membrane translocase complex | 2/1877 | 17/11342 | 0.798411175983904 | 0.999893668345172 | 0.954417503334379 | TOMM40/HSPA9 | 2 | FALSE | FALSE |
| robust_down | CC | GO:0005839 | proteasome core complex | 2/1877 | 17/11342 | 0.798411175983904 | 0.999893668345172 | 0.954417503334379 | PSMA7/PSMA3 | 2 | FALSE | FALSE |
| robust_down | CC | GO:0005847 | mRNA cleavage and polyadenylation specificity factor c | 2/1877 | 17/11342 | 0.798411175983904 | 0.999893668345172 | 0.954417503334379 | SSU72/WDR33 | 2 | FALSE | FALSE |
| robust_down | CC | GO:0097225 | sperm midpiece | 3/1877 | 25/11342 | 0.807504421087727 | 0.999893668345172 | 0.954417503334379 | VPS13A/AK2/VDAC2 | 3 | FALSE | FALSE |
| robust_down | CC | GO:1905368 | peptidase complex | 16/1877 | 115/11342 | 0.812015459159232 | 0.999893668345172 | 0.954417503334379 | PSMA7/THBD/PSMA3/ADRM1/CFH/TRRAP/PSMC5/PSM | 16 | FALSE | FALSE |
| robust_down | CC | GO:0005657 | replication fork | 8/1877 | 61/11342 | 0.813158355094406 | 0.999893668345172 | 0.954417503334379 | WRN/POLA1/PRIM2/BAZ1B/RFC1/TP53BP1/BCL6/ZMIZ2 | 8 | FALSE | FALSE |
| robust_down | CC | GO:0044306 | neuron projection terminus | 9/1877 | 68/11342 | 0.81461804361291 | 0.999893668345172 | 0.954417503334379 | BAIAP2/UNC13B/SLC1A1/TPBG/ACTB/FMR1/GOT1/ELK1 | 9 | FALSE | FALSE |
| robust_down | CC | GO:0030532 | small nuclear ribonucleoprotein complex | 10/1877 | 75/11342 | 0.816571825825031 | 0.999893668345172 | 0.954417503334379 | PRPF8/SNRNP200/SART1/SF3B2/PHF5A/SF3B1/DDX23/H | 10 | FALSE | FALSE |
| robust_down | CC | GO:0033017 | sarcoplasmic reticulum membrane | 4/1877 | 33/11342 | 0.819420725937953 | 0.999893668345172 | 0.954417503334379 | ATP2A2/ITPR2/JPH1/RYR2 | 4 | FALSE | FALSE |
| robust_down | CC | GO:0034704 | calcium channel complex | 4/1877 | 33/11342 | 0.819420725937953 | 0.999893668345172 | 0.954417503334379 | CACNA1H/PKD1/RYR2/SESTD1 | 4 | FALSE | FALSE |
| robust_down | CC | GO:0000428 | DNA-directed RNA polymerase complex | 12/1877 | 89/11342 | 0.821400190063106 | 0.999893668345172 | 0.954417503334379 | TAF11/POLA1/TRRAP/PRIM2/POLR3C/TCEA1/POLR3B/P | 12 | FALSE | FALSE |
| robust_down | CC | GO:0005865 | striated muscle thin filament | 2/1877 | 18/11342 | 0.824175261966033 | 0.999893668345172 | 0.954417503334379 | TMOD3/TMOD1 | 2 | FALSE | FALSE |
| robust_down | CC | GO:0016460 | myosin II complex | 2/1877 | 18/11342 | 0.824175261966033 | 0.999893668345172 | 0.954417503334379 | MYH6/MYL6 | 2 | FALSE | FALSE |
| robust_down | CC | GO:0098799 | outer mitochondrial membrane protein complex | 2/1877 | 18/11342 | 0.824175261966033 | 0.999893668345172 | 0.954417503334379 | TOMM40/HSPA9 | 2 | FALSE | FALSE |
| robust_down | CC | GO:0098982 | GABA-ergic synapse | 8/1877 | 62/11342 | 0.82720243748774 | 0.999893668345172 | 0.954417503334379 | NLGN2/LPAR1/RPS6/KIF5C/KCND3/SHROOM4/STRN4/G | 8 | FALSE | FALSE |
| robust_down | CC | GO:0005686 | U2 snRNP | 3/1877 | 26/11342 | 0.828712389339475 | 0.999893668345172 | 0.954417503334379 | SF3B2/PHF5A/SF3B1 | 3 | FALSE | FALSE |
| robust_down | CC | GO:0008305 | integrin complex | 3/1877 | 26/11342 | 0.828712389339475 | 0.999893668345172 | 0.954417503334379 | ITGB4/ITGA5/ITGA3 | 3 | FALSE | FALSE |
| robust_down | CC | GO:0031430 | M band | 3/1877 | 26/11342 | 0.828712389339475 | 0.999893668345172 | 0.954417503334379 | ENO1/PPP2R5A/SPTBN1 | 3 | FALSE | FALSE |
| robust_down | CC | GO:0097346 | INO80-type complex | 3/1877 | 26/11342 | 0.828712389339475 | 0.999893668345172 | 0.954417503334379 | YY1AP1/TRRAP/INO80 | 3 | FALSE | FALSE |
| robust_down | CC | GO:0097729 | 9+2 motile cilium | 10/1877 | 76/11342 | 0.829203410560889 | 0.999893668345172 | 0.954417503334379 | CTSH/CFAP77/HVCN1/VPS13A/AK2/ATP1A1/AK1/SLC9B | 10 | FALSE | FALSE |
| robust_down | CC | GO:0030117 | membrane coat | 11/1877 | 83/11342 | 0.830893298720421 | 0.999893668345172 | 0.954417503334379 | AP2A2/IGF2R/STON1/AP5B1/AP3S2/TBC1D5/SEC24C/SE | 11 | FALSE | FALSE |
| robust_down | CC | GO:0048475 | coated membrane | 11/1877 | 83/11342 | 0.830893298720421 | 0.999893668345172 | 0.954417503334379 | AP2A2/IGF2R/STON1/AP5B1/AP3S2/TBC1D5/SEC24C/SE | 11 | FALSE | FALSE |
| robust_down | CC | GO:0030880 | RNA polymerase complex | 12/1877 | 90/11342 | 0.832874539046914 | 0.999893668345172 | 0.954417503334379 | TAF11/POLA1/TRRAP/PRIM2/POLR3C/TCEA1/POLR3B/P | 12 | FALSE | FALSE |
| robust_down | CC | GO:0005788 | endoplasmic reticulum lumen | 33/1877 | 229/11342 | 0.833700975545818 | 0.999893668345172 | 0.954417503334379 | SERPING1/ADAMTS5/TOR1B/APOB/C3/TSPAN14/CSF1/ | 33 | FALSE | FALSE |
| robust_down | CC | GO:0000782 | telomere cap complex | 1/1877 | 10/11342 | 0.836330468590684 | 0.999893668345172 | 0.954417503334379 | XRCC5 | 1 | FALSE | FALSE |
| robust_down | CC | GO:0000783 | nuclear telomere cap complex | 1/1877 | 10/11342 | 0.836330468590684 | 0.999893668345172 | 0.954417503334379 | XRCC5 | 1 | FALSE | FALSE |
| robust_down | CC | GO:0000815 | ESCRT III complex | 1/1877 | 10/11342 | 0.836330468590684 | 0.999893668345172 | 0.954417503334379 | CHMP3 | 1 | FALSE | FALSE |
| robust_down | CC | GO:0000940 | outer kinetochore | 1/1877 | 10/11342 | 0.836330468590684 | 0.999893668345172 | 0.954417503334379 | SPC24 | 1 | FALSE | FALSE |
| robust_down | CC | GO:0005797 | Golgi medial cisterna | 1/1877 | 10/11342 | 0.836330468590684 | 0.999893668345172 | 0.954417503334379 | MAN2A1 | 1 | FALSE | FALSE |
| robust_down | CC | GO:0016281 | eukaryotic translation initiation factor 4F complex | 1/1877 | 10/11342 | 0.836330468590684 | 0.999893668345172 | 0.954417503334379 | EIF4E2 | 1 | FALSE | FALSE |
| robust_down | CC | GO:0030123 | AP-3 adaptor complex | 1/1877 | 10/11342 | 0.836330468590684 | 0.999893668345172 | 0.954417503334379 | AP3S2 | 1 | FALSE | FALSE |
| robust_down | CC | GO:0071014 | post-mRNA release spliceosomal complex | 1/1877 | 10/11342 | 0.836330468590684 | 0.999893668345172 | 0.954417503334379 | CWF19L2 | 1 | FALSE | FALSE |
| robust_down | CC | GO:0072546 | EMC complex | 1/1877 | 10/11342 | 0.836330468590684 | 0.999893668345172 | 0.954417503334379 | EMC1 | 1 | FALSE | FALSE |
| robust_down | CC | GO:0097449 | astrocyte projection | 1/1877 | 10/11342 | 0.836330468590684 | 0.999893668345172 | 0.954417503334379 | ADGRG1 | 1 | FALSE | FALSE |
| robust_down | CC | GO:0101019 | nucleolar exosome (RNase complex) | 1/1877 | 10/11342 | 0.836330468590684 | 0.999893668345172 | 0.954417503334379 | EXOSC6 | 1 | FALSE | FALSE |
| robust_down | CC | GO:0120103 | centriolar subdistal appendage | 1/1877 | 10/11342 | 0.836330468590684 | 0.999893668345172 | 0.954417503334379 | CCDC68 | 1 | FALSE | FALSE |
| robust_down | CC | GO:1904930 | amphisome membrane | 1/1877 | 10/11342 | 0.836330468590684 | 0.999893668345172 | 0.954417503334379 | CHMP3 | 1 | FALSE | FALSE |
| robust_down | CC | GO:1990062 | RPAP3/R2TP/prefoldin-like complex | 1/1877 | 10/11342 | 0.836330468590684 | 0.999893668345172 | 0.954417503334379 | URI1 | 1 | FALSE | FALSE |
| robust_down | CC | GO:1990877 | FNIP-folliculin RagC/D GAP | 1/1877 | 10/11342 | 0.836330468590684 | 0.999893668345172 | 0.954417503334379 | FNIP2 | 1 | FALSE | FALSE |

| set | ONTOLOGY | ID | Description | GeneRatio | BgRatio | pvalue | p.adjust | qvalue | geneID | Count | contains_NPPA | contains_NPPB |
|---|---|---|---|---|---|---|---|---|---|---|---|---|
| robust_down | CC | GO:0032420 | stereocilium | 4/1877 | 34/11342 | 0.837410881801561 | 0.999893668345172 | 0.954417503334379 | EPS8/MYO7A/SLC4A7/TRIOBP | 4 | FALSE | FALSE |
| robust_down | CC | GO:0030120 | vesicle coat | 7/1877 | 56/11342 | 0.841223937054558 | 0.999893668345172 | 0.954417503334379 | AP2A2/STON1/TBC1D5/SEC24C/SEC23B/EPS15/AP2A1 | 7 | FALSE | FALSE |
| robust_down | CC | GO:0032993 | protein-DNA complex | 16/1877 | 119/11342 | 0.8516240817882 | 0.999893668345172 | 0.954417503334379 | JUND/NUPR1/SP1/JUP/EP300/NPM1/POLA1/EPC1/FOS/ | 16 | FALSE | FALSE |
| robust_down | CC | GO:0046540 | U4/U6 x U5 tri-snRNP complex | 4/1877 | 35/11342 | 0.853873854345939 | 0.999893668345172 | 0.954417503334379 | PRPF8/SNRNP200/SART1/DDX23 | 4 | FALSE | FALSE |
| robust_down | CC | GO:0097526 | spliceosomal tri-snRNP complex | 4/1877 | 35/11342 | 0.853873854345939 | 0.999893668345172 | 0.954417503334379 | PRPF8/SNRNP200/SART1/DDX23 | 4 | FALSE | FALSE |
| robust_down | CC | GO:0097542 | ciliary tip | 4/1877 | 35/11342 | 0.853873854345939 | 0.999893668345172 | 0.954417503334379 | WDR19/IFT122/IFT140/WDR35 | 4 | FALSE | FALSE |
| robust_down | CC | GO:1905348 | endonuclease complex | 4/1877 | 35/11342 | 0.853873854345939 | 0.999893668345172 | 0.954417503334379 | TSEN2/RPP25/DHX9/PRKRA | 4 | FALSE | FALSE |
| robust_down | CC | GO:0001401 | SAM complex | 1/1877 | 11/11342 | 0.863440220660512 | 0.999893668345172 | 0.954417503334379 | HSPA9 | 1 | FALSE | FALSE |
| robust_down | CC | GO:0030677 | ribonuclease P complex | 1/1877 | 11/11342 | 0.863440220660512 | 0.999893668345172 | 0.954417503334379 | RPP25 | 1 | FALSE | FALSE |
| robust_down | CC | GO:0032797 | SMN complex | 1/1877 | 11/11342 | 0.863440220660512 | 0.999893668345172 | 0.954417503334379 | FMR1 | 1 | FALSE | FALSE |
| robust_down | CC | GO:0032809 | neuronal cell body membrane | 1/1877 | 11/11342 | 0.863440220660512 | 0.999893668345172 | 0.954417503334379 | KCNB1 | 1 | FALSE | FALSE |
| robust_down | CC | GO:0034361 | very-low-density lipoprotein particle | 1/1877 | 11/11342 | 0.863440220660512 | 0.999893668345172 | 0.954417503334379 | APOB | 1 | FALSE | FALSE |
| robust_down | CC | GO:0034385 | triglyceride-rich plasma lipoprotein particle | 1/1877 | 11/11342 | 0.863440220660512 | 0.999893668345172 | 0.954417503334379 | APOB | 1 | FALSE | FALSE |
| robust_down | CC | GO:0099092 | postsynaptic density, intracellular component | 1/1877 | 11/11342 | 0.863440220660512 | 0.999893668345172 | 0.954417503334379 | BAIAP2 | 1 | FALSE | FALSE |
| robust_down | CC | GO:0140275 | MIB complex | 1/1877 | 11/11342 | 0.863440220660512 | 0.999893668345172 | 0.954417503334379 | HSPA9 | 1 | FALSE | FALSE |
| robust_down | CC | GO:1902773 | GTPase activator complex | 1/1877 | 11/11342 | 0.863440220660512 | 0.999893668345172 | 0.954417503334379 | FNIP2 | 1 | FALSE | FALSE |
| robust_down | CC | GO:1990909 | Wnt signalosome | 1/1877 | 11/11342 | 0.863440220660512 | 0.999893668345172 | 0.954417503334379 | DVL1 | 1 | FALSE | FALSE |
| robust_down | CC | GO:0005697 | telomerase holoenzyme complex | 2/1877 | 20/11342 | 0.866986577839524 | 0.999893668345172 | 0.954417503334379 | HNRNPU/SMG7 | 2 | FALSE | FALSE |
| robust_down | CC | GO:0034045 | phagophore assembly site membrane | 2/1877 | 20/11342 | 0.866986577839524 | 0.999893668345172 | 0.954417503334379 | ULK1/ATG2B | 2 | FALSE | FALSE |
| robust_down | CC | GO:0043601 | nuclear replisome | 2/1877 | 20/11342 | 0.866986577839524 | 0.999893668345172 | 0.954417503334379 | POLA1/PRIM2 | 2 | FALSE | FALSE |
| robust_down | CC | GO:0099738 | cell cortex region | 2/1877 | 20/11342 | 0.866986577839524 | 0.999893668345172 | 0.954417503334379 | GPSM2/PKD2 | 2 | FALSE | FALSE |
| robust_down | CC | GO:0043596 | nuclear replication fork | 4/1877 | 36/11342 | 0.868897481591308 | 0.999893668345172 | 0.954417503334379 | POLA1/PRIM2/BAZ1B/ZMIZ2 | 4 | FALSE | FALSE |
| robust_down | CC | GO:0098791 | Golgi apparatus subcompartment | 43/1877 | 300/11342 | 0.870888368741074 | 0.999893668345172 | 0.954417503334379 | SMPD4/SLC9A7/CNST/TMEM87A/STX8/IGF2R/AKAP9/RA | 43 | FALSE | FALSE |
| robust_down | CC | GO:0120114 | Sm-like protein family complex | 11/1877 | 87/11342 | 0.872957133673758 | 0.999893668345172 | 0.954417503334379 | PRPF8/SNRNP200/SART1/SF3B2/PHF5A/SF3B1/FMR1/D | 11 | FALSE | FALSE |
| robust_down | CC | GO:1990752 | microtubule end | 3/1877 | 29/11342 | 0.880680327940108 | 0.999893668345172 | 0.954417503334379 | SPRY2/CDK5RAP2/CLIP4 | 3 | FALSE | FALSE |
| robust_down | CC | GO:0019005 | SCF ubiquitin ligase complex | 6/1877 | 52/11342 | 0.881362951590891 | 0.999893668345172 | 0.954417503334379 | FBXO42/FBXW5/AMN1/USP47/FBXL5/FBXO45 | 6 | FALSE | FALSE |
| robust_down | CC | GO:0016442 | RISC complex | 2/1877 | 21/11342 | 0.884595425835455 | 0.999893668345172 | 0.954417503334379 | DHX9/PRKRA | 2 | FALSE | FALSE |
| robust_down | CC | GO:0031258 | lamellipodium membrane | 2/1877 | 21/11342 | 0.884595425835455 | 0.999893668345172 | 0.954417503334379 | EPHA2/DPP4 | 2 | FALSE | FALSE |
| robust_down | CC | GO:0035145 | exon-exon junction complex | 2/1877 | 21/11342 | 0.884595425835455 | 0.999893668345172 | 0.954417503334379 | CCDC9/UPF2 | 2 | FALSE | FALSE |
| robust_down | CC | GO:0036379 | myofilament | 2/1877 | 21/11342 | 0.884595425835455 | 0.999893668345172 | 0.954417503334379 | TMOD3/TMOD1 | 2 | FALSE | FALSE |
| robust_down | CC | GO:0031464 | Cul4A-RING E3 ubiquitin ligase complex | 1/1877 | 12/11342 | 0.886061587337788 | 0.999893668345172 | 0.954417503334379 | CUL4B | 1 | FALSE | FALSE |
| robust_down | CC | GO:0034706 | sodium channel complex | 1/1877 | 12/11342 | 0.886061587337788 | 0.999893668345172 | 0.954417503334379 | SCN3A | 1 | FALSE | FALSE |
| robust_down | CC | GO:0042405 | nuclear inclusion body | 1/1877 | 12/11342 | 0.886061587337788 | 0.999893668345172 | 0.954417503334379 | NUP153 | 1 | FALSE | FALSE |
| robust_down | CC | GO:0044292 | dendrite terminus | 1/1877 | 12/11342 | 0.886061587337788 | 0.999893668345172 | 0.954417503334379 | PTCH1 | 1 | FALSE | FALSE |
| robust_down | CC | GO:0044753 | amphisome | 1/1877 | 12/11342 | 0.886061587337788 | 0.999893668345172 | 0.954417503334379 | CHMP3 | 1 | FALSE | FALSE |
| robust_down | CC | GO:0098985 | asymmetric, glutamatergic, excitatory synapse | 1/1877 | 12/11342 | 0.886061587337788 | 0.999893668345172 | 0.954417503334379 | SHISA6 | 1 | FALSE | FALSE |
| robust_down | CC | GO:1990907 | beta-catenin-TCF complex | 1/1877 | 12/11342 | 0.886061587337788 | 0.999893668345172 | 0.954417503334379 | TLE1 | 1 | FALSE | FALSE |
| robust_down | CC | GO:0005819 | spindle | 49/1877 | 343/11342 | 0.890224579315929 | 0.999893668345172 | 0.954417503334379 | GPSM2/STAG1/ZW10/PKP4/KLHL42/TPPP/ARHGAP6/ST | 49 | FALSE | FALSE |
| robust_down | CC | GO:0030018 | Z disc | 15/1877 | 117/11342 | 0.891051806249118 | 0.999893668345172 | 0.954417503334379 | JUP/PPP2R5A/PPP3CA/CSRP2/MYH6/KRT8/PLEC/FHL5/J | 15 | FALSE | FALSE |
| robust_down | CC | GO:0000307 | cyclin-dependent protein kinase holoenzyme complex | 6/1877 | 53/11342 | 0.892187086842798 | 0.999893668345172 | 0.954417503334379 | CDK13/CCNC/CDK2/CDK11B/CDK14/CCND3 | 6 | FALSE | FALSE |
| robust_down | CC | GO:0008023 | transcription elongation factor complex | 5/1877 | 46/11342 | 0.897971288538753 | 0.999893668345172 | 0.954417503334379 | CDK13/ICE1/ELL/SUPT6H/SSRP1 | 5 | FALSE | FALSE |
| robust_down | CC | GO:0000124 | SAGA complex | 2/1877 | 22/11342 | 0.900022493857541 | 0.999893668345172 | 0.954417503334379 | TRRAP/TADA2B | 2 | FALSE | FALSE |
| robust_down | CC | GO:0005732 | sno(s)RNA-containing ribonucleoprotein complex | 2/1877 | 22/11342 | 0.900022493857541 | 0.999893668345172 | 0.954417503334379 | RPP25/FBL | 2 | FALSE | FALSE |
| robust_down | CC | GO:0005849 | mRNA cleavage factor complex | 2/1877 | 22/11342 | 0.900022493857541 | 0.999893668345172 | 0.954417503334379 | SSU72/WDR33 | 2 | FALSE | FALSE |
| robust_down | CC | GO:0030894 | replisome | 2/1877 | 22/11342 | 0.900022493857541 | 0.999893668345172 | 0.954417503334379 | POLA1/PRIM2 | 2 | FALSE | FALSE |
| robust_down | CC | GO:0035371 | microtubule plus-end | 2/1877 | 22/11342 | 0.900022493857541 | 0.999893668345172 | 0.954417503334379 | CDK5RAP2/CLIP4 | 2 | FALSE | FALSE |
| robust_down | CC | GO:0005798 | Golgi-associated vesicle | 9/1877 | 76/11342 | 0.901297789854384 | 0.999893668345172 | 0.954417503334379 | IGF2R/CHIC2/RAB8B/FURIN/RAB8A/PKD1/RHOQ/AP2A1 | 9 | FALSE | FALSE |
| robust_down | CC | GO:0000812 | Swr1 complex | 1/1877 | 13/11342 | 0.904937350847671 | 0.999893668345172 | 0.954417503334379 | TRRAP | 1 | FALSE | FALSE |
| robust_down | CC | GO:0002116 | semaphorin receptor complex | 1/1877 | 13/11342 | 0.904937350847671 | 0.999893668345172 | 0.954417503334379 | PLXNB1 | 1 | FALSE | FALSE |
| robust_down | CC | GO:0008250 | oligosaccharyltransferase complex | 1/1877 | 13/11342 | 0.904937350847671 | 0.999893668345172 | 0.954417503334379 | RPN1 | 1 | FALSE | FALSE |
| robust_down | CC | GO:0034518 | RNA cap binding complex | 1/1877 | 13/11342 | 0.904937350847671 | 0.999893668345172 | 0.954417503334379 | EIF4E2 | 1 | FALSE | FALSE |
| robust_down | CC | GO:0044298 | cell body membrane | 1/1877 | 13/11342 | 0.904937350847671 | 0.999893668345172 | 0.954417503334379 | KCNB1 | 1 | FALSE | FALSE |
| robust_down | CC | GO:0045239 | tricarboxylic acid cycle heteromeric enzyme complex | 1/1877 | 13/11342 | 0.904937350847671 | 0.999893668345172 | 0.954417503334379 | OGDH | 1 | FALSE | FALSE |
| robust_down | CC | GO:0098574 | cytoplasmic side of lysosomal membrane | 1/1877 | 13/11342 | 0.904937350847671 | 0.999893668345172 | 0.954417503334379 | LITAF | 1 | FALSE | FALSE |
| robust_down | CC | GO:0000152 | nuclear ubiquitin ligase complex | 4/1877 | 39/11342 | 0.90623322599474 | 0.999893668345172 | 0.954417503334379 | PHC2/ANAPC5/MAD2L2/ANAPC1 | 4 | FALSE | FALSE |
| robust_down | CC | GO:0001673 | male germ cell nucleus | 4/1877 | 39/11342 | 0.90623322599474 | 0.999893668345172 | 0.954417503334379 | CDK2/SMAD5/KDM3A/CTCF | 4 | FALSE | FALSE |
| robust_down | CC | GO:0000314 | organellar small ribosomal subunit | 3/1877 | 31/11342 | 0.907025826290052 | 0.999893668345172 | 0.954417503334379 | MRPS5/MRPS25/MRPS23 | 3 | FALSE | FALSE |
| robust_down | CC | GO:0005763 | mitochondrial small ribosomal subunit | 3/1877 | 31/11342 | 0.907025826290052 | 0.999893668345172 | 0.954417503334379 | MRPS5/MRPS25/MRPS23 | 3 | FALSE | FALSE |
| robust_down | CC | GO:0042641 | actomyosin | 10/1877 | 84/11342 | 0.907438361109282 | 0.999893668345172 | 0.954417503334379 | TEK/FBLIM1/DBN1/CDC42BPA/MYH6/FAM107A/PTK2/ | 10 | FALSE | FALSE |
| robust_down | CC | GO:0005874 | microtubule | 47/1877 | 335/11342 | 0.911146381250216 | 0.999893668345172 | 0.954417503334379 | TCP11L1/TTLL5/SPRY2/ZW10/TPPP/BAIAP2/SHTN1/CD | 47 | FALSE | FALSE |
| robust_down | CC | GO:0015934 | large ribosomal subunit | 13/1877 | 106/11342 | 0.91161600952674 | 0.999893668345172 | 0.954417503334379 | MRPL36/MRPL34/RPL3/NPM1/RPL5/RPLP0/RPLP0P6/RP | 13 | FALSE | FALSE |
| robust_down | CC | GO:0098644 | complex of collagen trimers | 2/1877 | 23/11342 | 0.913507225745095 | 0.999893668345172 | 0.954417503334379 | COL4A4/COL5A3 | 2 | FALSE | FALSE |

| set | ONTOLOGY | ID | Description | GeneRatio | BgRatio | pvalue | p.adjust | qvalue | geneID | Count | contains_NPPA | contains_NPPB |
|---|---|---|---|---|---|---|---|---|---|---|---|---|
| robust_down | CC | GO:0005876 | spindle microtubule | 7/1877 | 63/11342 | 0.915184624249006 | 0.999893668345172 | 0.954417503334379 | ZW10/TUBG1/RAB11A/HNRNPU/CHMP3/HAUS2/PARP4 | 7 | FALSE | FALSE |
| robust_down | CC | GO:0000145 | exocyst | 1/1877 | 14/11342 | 0.920687425210715 | 0.999893668345172 | 0.954417503334379 | EXOC3 | 1 | FALSE | FALSE |
| robust_down | CC | GO:0000974 | Prp19 complex | 1/1877 | 14/11342 | 0.920687425210715 | 0.999893668345172 | 0.954417503334379 | CTNNBL1 | 1 | FALSE | FALSE |
| robust_down | CC | GO:0005891 | voltage-gated calcium channel complex | 1/1877 | 14/11342 | 0.920687425210715 | 0.999893668345172 | 0.954417503334379 | CACNA1H | 1 | FALSE | FALSE |
| robust_down | CC | GO:0016010 | dystrophin-associated glycoprotein complex | 1/1877 | 14/11342 | 0.920687425210715 | 0.999893668345172 | 0.954417503334379 | UTRN | 1 | FALSE | FALSE |
| robust_down | CC | GO:0030130 | clathrin coat of trans-Golgi network vesicle | 1/1877 | 14/11342 | 0.920687425210715 | 0.999893668345172 | 0.954417503334379 | AP2A1 | 1 | FALSE | FALSE |
| robust_down | CC | GO:0032982 | myosin filament | 1/1877 | 14/11342 | 0.920687425210715 | 0.999893668345172 | 0.954417503334379 | MYH6 | 1 | FALSE | FALSE |
| robust_down | CC | GO:0035098 | ESC/E(Z) complex | 1/1877 | 14/11342 | 0.920687425210715 | 0.999893668345172 | 0.954417503334379 | SIRT1 | 1 | FALSE | FALSE |
| robust_down | CC | GO:0043186 | P granule | 1/1877 | 14/11342 | 0.920687425210715 | 0.999893668345172 | 0.954417503334379 | TDRD9 | 1 | FALSE | FALSE |
| robust_down | CC | GO:0045495 | pole plasm | 1/1877 | 14/11342 | 0.920687425210715 | 0.999893668345172 | 0.954417503334379 | TDRD9 | 1 | FALSE | FALSE |
| robust_down | CC | GO:0060293 | germ plasm | 1/1877 | 14/11342 | 0.920687425210715 | 0.999893668345172 | 0.954417503334379 | TDRD9 | 1 | FALSE | FALSE |
| robust_down | CC | GO:0044391 | ribosomal subunit | 22/1877 | 171/11342 | 0.924476662651735 | 0.999893668345172 | 0.954417503334379 | RACK1/RPS2/MRPL36/RPS5/MRPL34/RPL3/NPM1/RPL5/ | 22 | FALSE | FALSE |
| robust_down | CC | GO:0030964 | NADH dehydrogenase complex | 4/1877 | 42/11342 | 0.933816983712294 | 0.999893668345172 | 0.954417503334379 | MT-ND1/MT-ND2/NDUFAF2/MT-ND6 | 4 | FALSE | FALSE |
| robust_down | CC | GO:0045271 | respiratory chain complex I | 4/1877 | 42/11342 | 0.933816983712294 | 0.999893668345172 | 0.954417503334379 | MT-ND1/MT-ND2/NDUFAF2/MT-ND6 | 4 | FALSE | FALSE |
| robust_down | CC | GO:0005581 | collagen trimer | 6/1877 | 58/11342 | 0.934488571822058 | 0.999893668345172 | 0.954417503334379 | MARCO/COL4A4/EDA/COL5A3/WDR33/FCN3 | 6 | FALSE | FALSE |
| robust_down | CC | GO:0005795 | Golgi stack | 13/1877 | 110/11342 | 0.934611027516292 | 0.999893668345172 | 0.954417503334379 | TMEM87A/AKAP9/FUT1/B4GALT3/MBTPS1/LPCAT2/HA | 13 | FALSE | FALSE |
| robust_down | CC | GO:0019908 | nuclear cyclin-dependent protein kinase holoenzyme co | 2/1877 | 25/11342 | 0.935510061997079 | 0.999893668345172 | 0.954417503334379 | CDK13/CCNC | 2 | FALSE | FALSE |
| robust_down | CC | GO:0032045 | guanyl-nucleotide exchange factor complex | 2/1877 | 25/11342 | 0.935510061997079 | 0.999893668345172 | 0.954417503334379 | EIF2B5/ELMO1 | 2 | FALSE | FALSE |
| robust_down | CC | GO:0000407 | phagophore assembly site | 3/1877 | 34/11342 | 0.936750953056539 | 0.999893668345172 | 0.954417503334379 | SNX30/ULK1/ATG2B | 3 | FALSE | FALSE |
| robust_down | CC | GO:0005801 | cis-Golgi network | 5/1877 | 51/11342 | 0.940366186394465 | 0.999893668345172 | 0.954417503334379 | AKAP9/UBXN2A/GOLGA5/VPS13B/MAN2A1 | 5 | FALSE | FALSE |
| robust_down | CC | GO:0030286 | dynein complex | 2/1877 | 26/11342 | 0.944409868051879 | 0.999893668345172 | 0.954417503334379 | DCTN2/DYNC1H1 | 2 | FALSE | FALSE |
| robust_down | CC | GO:0031672 | A band | 3/1877 | 35/11342 | 0.944520681060658 | 0.999893668345172 | 0.954417503334379 | ENO1/PPP2R5A/SPTBN1 | 3 | FALSE | FALSE |
| robust_down | CC | GO:0005868 | cytoplasmic dynein complex | 1/1877 | 16/11342 | 0.944794356090568 | 0.999893668345172 | 0.954417503334379 | DYNC1H1 | 1 | FALSE | FALSE |
| robust_down | CC | GO:0012510 | trans-Golgi network transport vesicle membrane | 1/1877 | 16/11342 | 0.944794356090568 | 0.999893668345172 | 0.954417503334379 | AP2A1 | 1 | FALSE | FALSE |
| robust_down | CC | GO:0035102 | PRC1 complex | 1/1877 | 16/11342 | 0.944794356090568 | 0.999893668345172 | 0.954417503334379 | PHC2 | 1 | FALSE | FALSE |
| robust_down | CC | GO:0044754 | autolysosome | 1/1877 | 16/11342 | 0.944794356090568 | 0.999893668345172 | 0.954417503334379 | STX17 | 1 | FALSE | FALSE |
| robust_down | CC | GO:0099091 | postsynaptic specialization, intracellular component | 1/1877 | 16/11342 | 0.944794356090568 | 0.999893668345172 | 0.954417503334379 | BAIAP2 | 1 | FALSE | FALSE |
| robust_down | CC | GO:0099243 | extrinsic component of synaptic membrane | 1/1877 | 16/11342 | 0.944794356090568 | 0.999893668345172 | 0.954417503334379 | AKAP9 | 1 | FALSE | FALSE |
| robust_down | CC | GO:0005840 | ribosome | 27/1877 | 211/11342 | 0.946167016874378 | 0.999893668345172 | 0.954417503334379 | RACK1/RPS2/MRPL36/RPS5/MRPL34/RPL3/NPM1/RPL5/ | 27 | FALSE | FALSE |
| robust_down | CC | GO:0031674 | I band | 15/1877 | 128/11342 | 0.950329245404086 | 0.999893668345172 | 0.954417503334379 | JUP/PPP2R5A/PPP3CA/CSRP2/MYH6/KRT8/PLEC/FHL5/J | 15 | FALSE | FALSE |
| robust_down | CC | GO:0032432 | actin filament bundle | 9/1877 | 84/11342 | 0.951100824427025 | 0.999893668345172 | 0.954417503334379 | TEK/FBLIM1/RFLNB/MYH6/FAM107A/PTK2/SHROOM4/[illegible] | 9 | FALSE | FALSE |
| robust_down | CC | GO:0032580 | Golgi cisterna membrane | 6/1877 | 61/11342 | 0.952118101602759 | 0.999893668345172 | 0.954417503334379 | TMEM87A/FUT1/B4GALT3/HACE1/CSGALNACT2/BCAP3 | 6 | FALSE | FALSE |
| robust_down | CC | GO:0014704 | intercalated disc | 4/1877 | 45/11342 | 0.953831418585245 | 0.999893668345172 | 0.954417503334379 | JUP/ATP2A2/DSG2/DSP | 4 | FALSE | FALSE |
| robust_down | CC | GO:0005614 | interstitial matrix | 1/1877 | 17/11342 | 0.953943304847234 | 0.999893668345172 | 0.954417503334379 | VIT | 1 | FALSE | FALSE |
| robust_down | CC | GO:0033276 | transcription factor TFTC complex | 1/1877 | 17/11342 | 0.953943304847234 | 0.999893668345172 | 0.954417503334379 | TRRAP | 1 | FALSE | FALSE |
| robust_down | CC | GO:0071004 | U2-type prespliceosome | 1/1877 | 17/11342 | 0.953943304847234 | 0.999893668345172 | 0.954417503334379 | SF3B1 | 1 | FALSE | FALSE |
| robust_down | CC | GO:0071010 | prespliceosome | 1/1877 | 17/11342 | 0.953943304847234 | 0.999893668345172 | 0.954417503334379 | SF3B1 | 1 | FALSE | FALSE |
| robust_down | CC | GO:0001725 | stress fiber | 8/1877 | 78/11342 | 0.958175146277644 | 0.999893668345172 | 0.954417503334379 | TEK/FBLIM1/MYH6/FAM107A/PTK2/SHROOM4/FLNB/A | 8 | FALSE | FALSE |
| robust_down | CC | GO:0097517 | contractile actin filament bundle | 8/1877 | 78/11342 | 0.958175146277644 | 0.999893668345172 | 0.954417503334379 | TEK/FBLIM1/MYH6/FAM107A/PTK2/SHROOM4/FLNB/A | 8 | FALSE | FALSE |
| robust_down | CC | GO:0034719 | SMN-Sm protein complex | 1/1877 | 18/11342 | 0.961576719134364 | 0.999893668345172 | 0.954417503334379 | FMR1 | 1 | FALSE | FALSE |
| robust_down | CC | GO:0045277 | respiratory chain complex IV | 1/1877 | 18/11342 | 0.961576719134364 | 0.999893668345172 | 0.954417503334379 | COX6A1 | 1 | FALSE | FALSE |
| robust_down | CC | GO:0016592 | mediator complex | 3/1877 | 38/11342 | 0.962823722040803 | 0.999893668345172 | 0.954417503334379 | MED8/CCNC/MED13L | 3 | FALSE | FALSE |
| robust_down | CC | GO:0016528 | sarcoplasm | 8/1877 | 80/11342 | 0.96564597235746 | 0.999893668345172 | 0.954417503334379 | GSN/SCN3A/ATP2A2/SERTAD1/PLEC/ITPR2/JPH1/RYR2 | 8 | FALSE | FALSE |
| robust_down | CC | GO:0031985 | Golgi cisterna | 8/1877 | 80/11342 | 0.96564597235746 | 0.999893668345172 | 0.954417503334379 | TMEM87A/FUT1/B4GALT3/HACE1/GOLGA5/CSGALNACT | 8 | FALSE | FALSE |
| robust_down | CC | GO:0031463 | Cul3-RING ubiquitin ligase complex | 5/1877 | 56/11342 | 0.966192470112069 | 0.999893668345172 | 0.954417503334379 | KBTBD2/KEAP1/KLHL42/RHOBTB2/SPOP | 5 | FALSE | FALSE |
| robust_down | CC | GO:0031970 | organelle envelope lumen | 9/1877 | 88/11342 | 0.966389304941592 | 0.999893668345172 | 0.954417503334379 | IGF2R/CLPB/CHCHD4/CD2AP/AK2/CCAR1/ALPL/PRELID3 | 9 | FALSE | FALSE |
| robust_down | CC | GO:0030017 | sarcomere | 22/1877 | 184/11342 | 0.967613313081271 | 0.999893668345172 | 0.954417503334379 | MMP2/JUP/SYNE1/ENO1/PPP2R5A/PPP3CA/TMOD3/CS | 22 | FALSE | FALSE |
| robust_down | CC | GO:0031461 | cullin-RING ubiquitin ligase complex | 21/1877 | 177/11342 | 0.967886936770674 | 0.999893668345172 | 0.954417503334379 | KBTBD2/KEAP1/ANKRD9/KLHL42/WDTC1/ANAPC5/ZER1 | 21 | FALSE | FALSE |
| robust_down | CC | GO:0031082 | BLOC complex | 1/1877 | 19/11342 | 0.967945537412781 | 0.999893668345172 | 0.954417503334379 | HPS1 | 1 | FALSE | FALSE |
| robust_down | CC | GO:0032806 | carboxy-terminal domain protein kinase complex | 1/1877 | 19/11342 | 0.967945537412781 | 0.999893668345172 | 0.954417503334379 | CDK13 | 1 | FALSE | FALSE |
| robust_down | CC | GO:0043073 | germ cell nucleus | 4/1877 | 48/11342 | 0.968129222682054 | 0.999893668345172 | 0.954417503334379 | CDK2/SMAD5/KDM3A/CTCF | 4 | FALSE | FALSE |
| robust_down | CC | GO:0008180 | COP9 signalosome | 2/1877 | 30/11342 | 0.969612063507303 | 0.999893668345172 | 0.954417503334379 | TMOD1/COPS3 | 2 | FALSE | FALSE |
| robust_down | CC | GO:0071007 | U2-type catalytic step 2 spliceosome | 2/1877 | 30/11342 | 0.969612063507303 | 0.999893668345172 | 0.954417503334379 | PRPF8/DHX8 | 2 | FALSE | FALSE |
| robust_down | CC | GO:0101031 | protein folding chaperone complex | 3/1877 | 40/11342 | 0.97168624351988 | 0.999893668345172 | 0.954417503334379 | TCP1/URI1/CCT7 | 3 | FALSE | FALSE |
| robust_down | CC | GO:0030016 | myofibril | 24/1877 | 201/11342 | 0.973252961500153 | 0.999893668345172 | 0.954417503334379 | MMP2/JUP/SYNE1/ENO1/PPP2R5A/PPP3CA/AHNAK/TM | 24 | FALSE | FALSE |
| robust_down | CC | GO:0031462 | Cul2-RING ubiquitin ligase complex | 1/1877 | 21/11342 | 0.977692353915433 | 0.999893668345172 | 0.954417503334379 | ZER1 | 1 | FALSE | FALSE |
| robust_down | CC | GO:0044322 | endoplasmic reticulum quality control compartment | 1/1877 | 21/11342 | 0.977692353915433 | 0.999893668345172 | 0.954417503334379 | EDEM2 | 1 | FALSE | FALSE |
| robust_down | CC | GO:0031519 | PcG protein complex | 3/1877 | 42/11342 | 0.978520494210955 | 0.999893668345172 | 0.954417503334379 | ASXL1/PHC2/SIRT1 | 3 | FALSE | FALSE |
| robust_down | CC | GO:0000151 | ubiquitin ligase complex | 37/1877 | 296/11342 | 0.979086712271325 | 0.999893668345172 | 0.954417503334379 | PHC2/KBTBD2/KEAP1/MED8/ANKRD9/KLHL42/FAM8A1 | 37 | FALSE | FALSE |
| robust_down | CC | GO:0000315 | organellar large ribosomal subunit | 4/1877 | 52/11342 | 0.980835636339115 | 0.999893668345172 | 0.954417503334379 | MRPL36/MRPL34/MRPS30/MRPL3 | 4 | FALSE | FALSE |
| robust_down | CC | GO:0005762 | mitochondrial large ribosomal subunit | 4/1877 | 52/11342 | 0.980835636339115 | 0.999893668345172 | 0.954417503334379 | MRPL36/MRPL34/MRPS30/MRPL3 | 4 | FALSE | FALSE |
| robust_down | CC | GO:0031941 | filamentous actin | 1/1877 | 22/11342 | 0.981390918680094 | 0.999893668345172 | 0.954417503334379 | CD2AP | 1 | FALSE | FALSE |

| set | ONTOLOGY | ID | Description | GeneRatio | BgRatio | pvalue | p.adjust | qvalue | geneID | Count | contains_NPPA | contains_NPPB |
|---|---|---|---|---|---|---|---|---|---|---|---|---|
| robust_down | CC | GO:0030660 | Golgi-associated vesicle membrane | 3/1877 | 44/11342 | 0.983763916587627 | 0.999893668345172 | 0.954417503334379 | PKD1/RHOQ/AP2A1 | 3 | FALSE | FALSE |
| robust_down | CC | GO:0043195 | terminal bouton | 1/1877 | 23/11342 | 0.98447654108623 | 0.999893668345172 | 0.954417503334379 | UNC13B | 1 | FALSE | FALSE |
| robust_down | CC | GO:0098798 | mitochondrial protein-containing complex | 18/1877 | 165/11342 | 0.984685106337105 | 0.999893668345172 | 0.954417503334379 | MRPL36/ACACB/MRPL34/ISCA1/MRPS5/MRPS25/TOM[illegible] | 18 | FALSE | FALSE |
| robust_down | CC | GO:0043292 | contractile muscle fiber | 24/1877 | 209/11342 | 0.98477113214047 | 0.999893668345172 | 0.954417503334379 | MMP2/JUP/SYNE1/ENO1/PPP2R5A/PPP3CA/AHNAK/TM | 24 | FALSE | FALSE |
| robust_down | CC | GO:0070461 | SAGA-type complex | 2/1877 | 35/11342 | 0.985978693977019 | 0.999893668345172 | 0.954417503334379 | TRRAP/TADA2B | 2 | FALSE | FALSE |
| robust_down | CC | GO:0000313 | organellar ribosome | 7/1877 | 82/11342 | 0.988243546431557 | 0.999893668345172 | 0.954417503334379 | MRPL36/MRPL34/MRPS5/MRPS25/MRPS30/MRPL3/MR | 7 | FALSE | FALSE |
| robust_down | CC | GO:0005761 | mitochondrial ribosome | 7/1877 | 82/11342 | 0.988243546431557 | 0.999893668345172 | 0.954417503334379 | MRPL36/MRPL34/MRPS5/MRPS25/MRPS30/MRPL3/MR | 7 | FALSE | FALSE |
| robust_down | CC | GO:0005684 | U2-type spliceosomal complex | 8/1877 | 91/11342 | 0.989071776640668 | 0.999893668345172 | 0.954417503334379 | PRPF8/SNRNP200/SART1/SF3B2/PHF5A/SF3B1/IK/DHX8 | 8 | FALSE | FALSE |
| robust_down | CC | GO:0016591 | RNA polymerase II, holoenzyme | 5/1877 | 66/11342 | 0.989919498474364 | 0.999893668345172 | 0.954417503334379 | TAF11/TRRAP/TCEA1/TAF4B/TAF8 | 5 | FALSE | FALSE |
| robust_down | CC | GO:0098800 | inner mitochondrial membrane protein complex | 3/1877 | 48/11342 | 0.990813487770752 | 0.999893668345172 | 0.954417503334379 | TIMM50/PDSS2/HSPA9 | 3 | FALSE | FALSE |
| robust_down | CC | GO:0005875 | microtubule associated complex | 9/1877 | 101/11342 | 0.990952029785784 | 0.999893668345172 | 0.954417503334379 | SHTN1/KIF16B/HAUS2/KIF5C/DCTN2/KATNA1/KLC2/ND | 9 | FALSE | FALSE |
| robust_down | CC | GO:0070847 | core mediator complex | 1/1877 | 26/11342 | 0.990989820995325 | 0.999893668345172 | 0.954417503334379 | MED8 | 1 | FALSE | FALSE |
| robust_down | CC | GO:0090543 | Flemming body | 1/1877 | 27/11342 | 0.992484351394033 | 0.999893668345172 | 0.954417503334379 | IST1 | 1 | FALSE | FALSE |
| robust_down | CC | GO:0016529 | sarcoplasmic reticulum | 4/1877 | 61/11342 | 0.994200874159106 | 0.999893668345172 | 0.954417503334379 | ATP2A2/ITPR2/JPH1/RYR2 | 4 | FALSE | FALSE |
| robust_down | CC | GO:0070069 | cytochrome complex | 1/1877 | 32/11342 | 0.996965988766137 | 0.999893668345172 | 0.954417503334379 | COX6A1 | 1 | FALSE | FALSE |
| robust_down | CC | GO:0019866 | organelle inner membrane | 55/1877 | 454/11342 | 0.997044595388787 | 0.999893668345172 | 0.954417503334379 | MRPL36/CHDH/MRPL34/TMEM201/MRPS5/SLC25A43/[illegible] | 55 | FALSE | FALSE |
| robust_down | CC | GO:0005758 | mitochondrial intermembrane space | 5/1877 | 79/11342 | 0.998139095297415 | 0.999893668345172 | 0.954417503334379 | CLPB/CHCHD4/AK2/ALPL/PRELID3B | 5 | FALSE | FALSE |
| robust_down | CC | GO:0098803 | respiratory chain complex | 5/1877 | 81/11342 | 0.99857856705254 | 0.999893668345172 | 0.954417503334379 | MT-ND1/MT-ND2/NDUFAF2/MT-ND6/COX6A1 | 5 | FALSE | FALSE |
| robust_down | CC | GO:0005743 | mitochondrial inner membrane | 47/1877 | 413/11342 | 0.998946004405303 | 0.999893668345172 | 0.954417503334379 | MRPL36/CHDH/MRPL34/MRPS5/SLC25A43/MT-ND1/M[illegible] | 47 | FALSE | FALSE |
| robust_down | CC | GO:0005759 | mitochondrial matrix | 49/1877 | 459/11342 | 0.999893668345172 | 0.999893668345172 | 0.954417503334379 | ACSM3/COASY/MRPL36/ACACB/MRPL34/MPST/ISCA1/A | 49 | FALSE | FALSE |
| robust_up | BP | GO:0039530 | MDA-5 signaling pathway | 7/1235 | 10/10880 | 2.10163694122991E-05 | 0.0980623796777877 | 0.0980623796777877 | OAS3/DDX60/C1QBP/IRF7/IFIH1/TKFC/DHX58 | 7 | FALSE | FALSE |
| robust_up | BP | GO:0009615 | response to virus | 56/1235 | 312/10880 | 0.0003113789176356 | 0.726447014843886 | 0.726447014843886 | ODC1/BAX/HSPB1/EXT1/PCBP2/DDX60L/SPN/CXCL9/GB | 56 | FALSE | FALSE |
| robust_up | BP | GO:0033540 | fatty acid beta-oxidation using acyl-CoA oxidase | 6/1235 | 11/10880 | 0.0005887736838141 | 0.749579180735299 | 0.749579180735299 | EHHADH/CRAT/ACAA1/DECR2/ACOX2/SCP2 | 6 | FALSE | FALSE |
| robust_up | BP | GO:0051607 | defense response to virus | 44/1235 | 237/10880 | 0.0006425882389501 | 0.749579180735299 | 0.749579180735299 | PCBP2/DDX60L/SPN/CXCL9/GBP1/IFI44L/ISG15/NLRC5/ | 44 | FALSE | FALSE |
| robust_up | BP | GO:0140374 | antiviral innate immune response | 16/1235 | 60/10880 | 0.0008033846830831 | 0.749718586253211 | 0.749718586253211 | OAS3/TRIM22/OAS1/OAS2/DUS2/IFIT2/IFIT1/USP20/IF | 16 | FALSE | FALSE |
| robust_up | BP | GO:0006520 | amino acid metabolic process | 34/1235 | 176/10880 | 0.0012603826247123 | 0.980157554484647 | 0.980157554484647 | PYCR2/ODC1/SDSL/DDO/PARS2/ALDH4A1/ALDH18A1/N | 34 | FALSE | FALSE |
| robust_up | BP | GO:0050731 | positive regulation of peptidyl-tyrosine phosphorylation | 10/1235 | 31/10880 | 0.0016127907471119 | 0.999997914989212 | 0.999997914989212 | UNC119/CTF1/PARP14/PARP9/SRCIN1/FGFR3/ARHGEF2 | 10 | FALSE | FALSE |
| robust_up | BP | GO:1903008 | organelle disassembly | 17/1235 | 72/10880 | 0.002399247857619 | 0.999997914989212 | 0.999997914989212 | VRK1/LRRC49/TTLL1/GFM2/EIF2D/TRIP4/DENR/RCHY1/ | 17 | FALSE | FALSE |
| robust_up | BP | GO:0009064 | glutamine family amino acid metabolic process | 11/1235 | 38/10880 | 0.0025447372162938 | 0.999997914989212 | 0.999997914989212 | PYCR2/ODC1/ALDH4A1/ALDH18A1/NOS1/SIRT4/ADHFE1 | 11 | FALSE | FALSE |
| robust_up | BP | GO:0090199 | regulation of release of cytochrome c from mitochondria | 11/1235 | 38/10880 | 0.0025447372162938 | 0.999997914989212 | 0.999997914989212 | BAX/GHITM/IFI6/CLU/PSMD10/NOL3/BAK1/BBC3/PARL | 11 | FALSE | FALSE |
| robust_up | BP | GO:0170039 | proteinogenic amino acid metabolic process | 22/1235 | 104/10880 | 0.0027288855674858 | 0.999997914989212 | 0.999997914989212 | PYCR2/ODC1/SDSL/DDO/ALDH4A1/ALDH18A1/NOS1/PS | 22 | FALSE | FALSE |
| robust_up | BP | GO:0048515 | spermatid differentiation | 23/1235 | 112/10880 | 0.0032973186108278 | 0.999997914989212 | 0.999997914989212 | JAM3/BAX/TTLL1/TUBA8/BBS2/DYNLL1/VDAC3/ZMYND1 | 23 | FALSE | FALSE |
| robust_up | BP | GO:0060339 | negative regulation of type I interferon-mediated signal | 7/1235 | 19/10880 | 0.003502111422713 | 0.999997914989212 | 0.999997914989212 | ISG15/SMIM30/NLRC5/OAS3/OAS1/STAT2/USP18 | 7 | FALSE | FALSE |
| robust_up | BP | GO:0016054 | organic acid catabolic process | 31/1235 | 169/10880 | 0.0045849991757986 | 0.999997914989212 | 0.999997914989212 | SDSL/DDO/TYSND1/EHHADH/ALDH4A1/ACADM/CRAT/[illegible] | 31 | FALSE | FALSE |
| robust_up | BP | GO:0046395 | carboxylic acid catabolic process | 31/1235 | 169/10880 | 0.0045849991757986 | 0.999997914989212 | 0.999997914989212 | SDSL/DDO/TYSND1/EHHADH/ALDH4A1/ACADM/CRAT/[illegible] | 31 | FALSE | FALSE |
| robust_up | BP | GO:0042531 | positive regulation of tyrosine phosphorylation of STAT | 5/1235 | 11/10880 | 0.0047948006682002 | 0.999997914989212 | 0.999997914989212 | CTF1/PARP14/PARP9/FGFR3/KIT | 5 | FALSE | FALSE |
| robust_up | BP | GO:0071360 | cellular response to exogenous dsRNA | 5/1235 | 11/10880 | 0.0047948006682002 | 0.999997914989212 | 0.999997914989212 | OAS3/OAS1/IFIT1/ZCCHC3/IFIH1 | 5 | FALSE | FALSE |
| robust_up | BP | GO:0032790 | ribosome disassembly | 11/1235 | 41/10880 | 0.0048613750390194 | 0.999997914989212 | 0.999997914989212 | GFM2/EIF2D/TRIP4/DENR/RCHY1/CDK5RAP3/PTRH1/EL | 11 | FALSE | FALSE |
| robust_up | BP | GO:0090201 | negative regulation of release of cytochrome c from mit | 7/1235 | 20/10880 | 0.0048672567599707 | 0.999997914989212 | 0.999997914989212 | GHITM/IFI6/CLU/PSMD10/NOL3/BAK1/PARL | 7 | FALSE | FALSE |
| robust_up | BP | GO:0006120 | mitochondrial electron transport, NADH to ubiquinone | 12/1235 | 47/10880 | 0.0051608282564834 | 0.999997914989212 | 0.999997914989212 | NDUFB8/NDUFV3/NDUFB5/DLD/MT-ND4L/NDUFB1/ND | 12 | FALSE | FALSE |
| robust_up | BP | GO:0042773 | ATP synthesis coupled electron transport | 19/1235 | 90/10880 | 0.0052609609739705 | 0.999997914989212 | 0.999997914989212 | COX7A2L/NDUFB8/NDUFV3/COX8A/GHITM/NDUFB5/DL | 19 | FALSE | FALSE |
| robust_up | BP | GO:0042775 | mitochondrial ATP synthesis coupled electron transport | 19/1235 | 90/10880 | 0.0052609609739705 | 0.999997914989212 | 0.999997914989212 | COX7A2L/NDUFB8/NDUFV3/COX8A/GHITM/NDUFB5/DL | 19 | FALSE | FALSE |
| robust_up | BP | GO:0022904 | respiratory electron transport chain | 21/1235 | 103/10880 | 0.0052970631496539 | 0.999997914989212 | 0.999997914989212 | COX7A2L/NDUFB8/NDUFV3/COX8A/GHITM/NDUFB5/DL | 21 | FALSE | FALSE |
| robust_up | BP | GO:0170033 | L-amino acid metabolic process | 22/1235 | 111/10880 | 0.0062186968480932 | 0.999997914989212 | 0.999997914989212 | PYCR2/ODC1/SDSL/DDO/ALDH4A1/ALDH18A1/NOS1/PS | 22 | FALSE | FALSE |
| robust_up | BP | GO:0019395 | fatty acid oxidation | 18/1235 | 85/10880 | 0.0062871137932514 | 0.999997914989212 | 0.999997914989212 | TYSND1/EHHADH/ACADM/CRAT/FMO4/IVD/ETFA/ADH5 | 18 | FALSE | FALSE |
| robust_up | BP | GO:0043433 | negative regulation of DNA-binding transcription factor a | 13/1235 | 54/10880 | 0.0062885817005813 | 0.999997914989212 | 0.999997914989212 | MTURN/NR0B2/PRMT2/NLRC5/SUMO1/ESR1/CDK5RAP3 | 13 | FALSE | FALSE |
| robust_up | BP | GO:0000018 | regulation of DNA recombination | 20/1235 | 98/10880 | 0.0063378061342731 | 0.999997914989212 | 0.999997914989212 | HELB/MEAF6/PARP3/MAGEF1/RECQL5/PTPRC/WDR48/ | 20 | FALSE | FALSE |
| robust_up | BP | GO:0006281 | DNA repair | 75/1235 | 500/10880 | 0.0065820885799817 | 0.999997914989212 | 0.999997914989212 | TTF2/CBX8/SWI5/UNG/HELB/MEAF6/RECQL/POLI/PAR | 75 | FALSE | FALSE |
| robust_up | BP | GO:0045911 | positive regulation of DNA recombination | 14/1235 | 61/10880 | 0.0073092345208337 | 0.999997914989212 | 0.999997914989212 | MEAF6/PTPRC/WDR48/RUVBL1/KMT5C/PRMT1/MSH2/[illegible] | 14 | FALSE | FALSE |
| robust_up | BP | GO:0007283 | spermatogenesis | 51/1235 | 320/10880 | 0.0074214268583668 | 0.999997914989212 | 0.999997914989212 | JAM3/BAX/RGS2/TTLL1/HERC4/TUBA8/DPCD/BBS2/DYN | 51 | FALSE | FALSE |
| robust_up | BP | GO:0006310 | DNA recombination | 39/1235 | 232/10880 | 0.0075759767966151 | 0.999997914989212 | 0.999997914989212 | SWI5/UNG/HMGB3/HELB/MEAF6/RECQL/PARP3/RAD52 | 39 | FALSE | FALSE |
| robust_up | BP | GO:0048232 | male gamete generation | 52/1235 | 328/10880 | 0.0076618182032124 | 0.999997914989212 | 0.999997914989212 | JAM3/BAX/RGS2/TTLL1/HERC4/TUBA8/DPCD/BBS2/DYN | 52 | FALSE | FALSE |
| robust_up | BP | GO:0044782 | cilium organization | 45/1235 | 277/10880 | 0.0081609675103569 | 0.999997914989212 | 0.999997914989212 | NEK1/LRRC49/BBS10/TTLL1/BBS2/FAM149B1/TTC8/DY | 45 | FALSE | FALSE |
| robust_up | BP | GO:0009063 | amino acid catabolic process | 15/1235 | 68/10880 | 0.0082115748026053 | 0.999997914989212 | 0.999997914989212 | SDSL/DDO/ALDH4A1/NOS1/IVD/DLD/ETFA/HYKK/QDPR/ | 15 | FALSE | FALSE |
| robust_up | BP | GO:0060271 | cilium assembly | 42/1235 | 257/10880 | 0.0093618597076524 | 0.999997914989212 | 0.999997914989212 | NEK1/BBS10/TTLL1/BBS2/FAM149B1/TTC8/DYNLL1/VD | 42 | FALSE | FALSE |
| robust_up | BP | GO:0006119 | oxidative phosphorylation | 22/1235 | 115/10880 | 0.0094872650206825 | 0.999997914989212 | 0.999997914989212 | COX7A2L/NDUFB8/NDUFV3/COX8A/GHITM/NDUFB5/U[illegible] | 22 | FALSE | FALSE |
| robust_up | BP | GO:0034440 | lipid oxidation | 18/1235 | 89/10880 | 0.0102237404353858 | 0.999997914989212 | 0.999997914989212 | TYSND1/EHHADH/ACADM/CRAT/FMO4/IVD/ETFA/ADH5 | 18 | FALSE | FALSE |
| robust_up | BP | GO:0007276 | gamete generation | 66/1235 | 440/10880 | 0.0103834842989882 | 0.999997914989212 | 0.999997914989212 | JAM3/BAX/RGS2/SKA2/TTLL1/HERC4/TUBA8/DPCD/BBS | 66 | FALSE | FALSE |
| robust_up | BP | GO:0120178 | steroid hormone biosynthetic process | 8/1235 | 28/10880 | 0.0104562712269653 | 0.999997914989212 | 0.999997914989212 | HSD17B12/CLCN2/CYP11A1/HSD17B8/DHRS11/NR3C1/S | 8 | FALSE | FALSE |
| robust_up | BP | GO:0042509 | regulation of tyrosine phosphorylation of STAT protein | 5/1235 | 13/10880 | 0.0110032942252951 | 0.999997914989212 | 0.999997914989212 | CTF1/PARP14/PARP9/FGFR3/KIT | 5 | FALSE | FALSE |
| robust_up | BP | GO:0022900 | electron transport chain | 21/1235 | 110/10880 | 0.0113549235220061 | 0.999997914989212 | 0.999997914989212 | COX7A2L/NDUFB8/NDUFV3/COX8A/GHITM/NDUFB5/DL | 21 | FALSE | FALSE |
| robust_up | BP | GO:0043039 | tRNA aminoacylation | 7/1235 | 23/10880 | 0.0113637858517628 | 0.999997914989212 | 0.999997914989212 | PARS2/EARS2/TARS2/GATB/YARS2/HARS2/NARS2 | 7 | FALSE | FALSE |

| set | ONTOLOGY | ID | Description | GeneRatio | BgRatio | pvalue | p.adjust | qvalue | geneID | Count | contains_NPPA | contains_NPPB |
|---|---|---|---|---|---|---|---|---|---|---|---|---|
| robust_up | BP | GO:0045830 | positive regulation of isotype switching | 6/1235 | 18/10880 | 0.0117565316018673 | 0.999997914989212 | 0.999997914989212 | PTPRC/KMT5C/MSH2/PMS2/PAXIP1/HMCES | 6 | FALSE | FALSE |
| robust_up | BP | GO:0019646 | aerobic electron transport chain | 17/1235 | 84/10880 | 0.0122687543587583 | 0.999997914989212 | 0.999997914989212 | COX7A2L/NDUFB8/NDUFV3/COX8A/NDUFB5/DLD/MT-N | 17 | FALSE | FALSE |
| robust_up | BP | GO:0007286 | spermatid development | 20/1235 | 104/10880 | 0.0122781412007916 | 0.999997914989212 | 0.999997914989212 | JAM3/TTLL1/TUBA8/BBS2/DYNLL1/VDAC3/ZMYND12/IC | 20 | FALSE | FALSE |
| robust_up | BP | GO:0006302 | double-strand break repair | 41/1235 | 255/10880 | 0.013240472531818 | 0.999997914989212 | 0.999997914989212 | SWI5/HELB/MEAF6/RECQL/PARP3/RAD52/MAGEF1/PN | 41 | FALSE | FALSE |
| robust_up | BP | GO:1901605 | alpha-amino acid metabolic process | 23/1235 | 126/10880 | 0.0141288274594263 | 0.999997914989212 | 0.999997914989212 | PYCR2/ODC1/SDSL/DDO/ALDH4A1/ALDH18A1/NOS1/PS | 23 | FALSE | FALSE |
| robust_up | BP | GO:0001836 | release of cytochrome c from mitochondria | 11/1235 | 47/10880 | 0.0142400485837855 | 0.999997914989212 | 0.999997914989212 | BAX/GHITM/IFI6/CLU/PSMD10/NOL3/BAK1/BBC3/PARL | 11 | FALSE | FALSE |
| robust_up | BP | GO:0043038 | amino acid activation | 7/1235 | 24/10880 | 0.0145065116860847 | 0.999997914989212 | 0.999997914989212 | PARS2/EARS2/TARS2/GATB/YARS2/HARS2/NARS2 | 7 | FALSE | FALSE |
| robust_up | BP | GO:0051090 | regulation of DNA-binding transcription factor activity | 24/1235 | 134/10880 | 0.0154708912251758 | 0.999997914989212 | 0.999997914989212 | MTURN/NR0B2/PRMT2/NLRC5/SUMO1/ESR1/CLU/PRDX | 24 | FALSE | FALSE |
| robust_up | BP | GO:0048714 | positive regulation of oligodendrocyte differentiation | 5/1235 | 14/10880 | 0.0155432120982132 | 0.999997914989212 | 0.999997914989212 | IL34/TENM4/CLCN2/MDK/PTN | 5 | FALSE | FALSE |
| robust_up | BP | GO:0042770 | signal transduction in response to DNA damage | 28/1235 | 163/10880 | 0.0162815890654176 | 0.999997914989212 | 0.999997914989212 | CCND1/BRSK1/FBXO4/RPS27L/CRADD/TIPRL/PARP9/RH | 28 | FALSE | FALSE |
| robust_up | BP | GO:0044282 | small molecule catabolic process | 40/1235 | 251/10880 | 0.0163927136064167 | 0.999997914989212 | 0.999997914989212 | SDSL/DDO/TYSND1/EHHADH/ALDH4A1/ACADM/CRAT/P | 40 | FALSE | FALSE |
| robust_up | BP | GO:0022412 | cellular process involved in reproduction in multicellula | 35/1235 | 215/10880 | 0.0175589485484016 | 0.999997914989212 | 0.999997914989212 | JAM3/BAX/TTLL1/TUBA8/BBS2/DYNLL1/VDAC3/PRDM1 | 35 | FALSE | FALSE |
| robust_up | BP | GO:0001960 | negative regulation of cytokine-mediated signaling path | 13/1235 | 61/10880 | 0.0176825306649415 | 0.999997914989212 | 0.999997914989212 | APOA1/ISG15/SMIM30/NLRC5/OAS3/PARP14/PTPRC/OA | 13 | FALSE | FALSE |
| robust_up | BP | GO:0006298 | mismatch repair | 7/1235 | 25/10880 | 0.0182228177942708 | 0.999997914989212 | 0.999997914989212 | RPA1/XPC/MSH2/PMS2/RPA3/MUTYH/PMS2P1 | 7 | FALSE | FALSE |
| robust_up | BP | GO:0045191 | regulation of isotype switching | 7/1235 | 25/10880 | 0.0182228177942708 | 0.999997914989212 | 0.999997914989212 | PARP3/PTPRC/KMT5C/MSH2/PMS2/PAXIP1/HMCES | 7 | FALSE | FALSE |
| robust_up | BP | GO:0042776 | proton motive force-driven mitochondrial ATP synthesis | 11/1235 | 49/10880 | 0.0193168649674112 | 0.999997914989212 | 0.999997914989212 | NDUFB8/NDUFV3/NDUFB5/MT-ND4L/DNAJC30/NDUFB | 11 | FALSE | FALSE |
| robust_up | BP | GO:0006596 | polyamine biosynthetic process | 4/1235 | 10/10880 | 0.0197648524009001 | 0.999997914989212 | 0.999997914989212 | ODC1/OAZ2/SMS/AZIN2 | 4 | FALSE | FALSE |
| robust_up | BP | GO:0018200 | peptidyl-glutamic acid modification | 4/1235 | 10/10880 | 0.0197648524009001 | 0.999997914989212 | 0.999997914989212 | TTLL1/CEP41/AGBL5/CFAP20 | 4 | FALSE | FALSE |
| robust_up | BP | GO:0042451 | purine nucleoside biosynthetic process | 4/1235 | 10/10880 | 0.0197648524009001 | 0.999997914989212 | 0.999997914989212 | HPRT1/ADA2/NT5E/MTAP | 4 | FALSE | FALSE |
| robust_up | BP | GO:0042455 | ribonucleoside biosynthetic process | 4/1235 | 10/10880 | 0.0197648524009001 | 0.999997914989212 | 0.999997914989212 | HPRT1/ADA2/NT5E/MTAP | 4 | FALSE | FALSE |
| robust_up | BP | GO:0044849 | estrous cycle | 4/1235 | 10/10880 | 0.0197648524009001 | 0.999997914989212 | 0.999997914989212 | MDK/GNRH1/PTN/SLC26A6 | 4 | FALSE | FALSE |
| robust_up | BP | GO:0046129 | purine ribonucleoside biosynthetic process | 4/1235 | 10/10880 | 0.0197648524009001 | 0.999997914989212 | 0.999997914989212 | HPRT1/ADA2/NT5E/MTAP | 4 | FALSE | FALSE |
| robust_up | BP | GO:0048291 | isotype switching to IgG isotypes | 4/1235 | 10/10880 | 0.0197648524009001 | 0.999997914989212 | 0.999997914989212 | PTPRC/MSH2/PMS2/PAXIP1 | 4 | FALSE | FALSE |
| robust_up | BP | GO:0042446 | hormone biosynthetic process | 9/1235 | 37/10880 | 0.0199776054915263 | 0.999997914989212 | 0.999997914989212 | HSD17B12/DIO2/CLCN2/CYP11A1/HSD17B8/DHRS11/NR | 9 | FALSE | FALSE |
| robust_up | BP | GO:0006635 | fatty acid beta-oxidation | 13/1235 | 62/10880 | 0.0201237816014742 | 0.999997914989212 | 0.999997914989212 | TYSND1/EHHADH/ACADM/CRAT/IVD/ETFA/SESN2/ACAA | 13 | FALSE | FALSE |
| robust_up | BP | GO:0003351 | epithelial cilium movement involved in extracellular fl | 6/1235 | 20/10880 | 0.0201515528060786 | 0.999997914989212 | 0.999997914989212 | TTLL1/DPCD/CCDC40/STK36/NME5/NPHP3 | 6 | FALSE | FALSE |
| robust_up | BP | GO:0006418 | tRNA aminoacylation for protein translation | 6/1235 | 20/10880 | 0.0201515528060786 | 0.999997914989212 | 0.999997914989212 | PARS2/EARS2/TARS2/YARS2/HARS2/NARS2 | 6 | FALSE | FALSE |
| robust_up | BP | GO:0007260 | tyrosine phosphorylation of STAT protein | 5/1235 | 15/10880 | 0.0211796291857169 | 0.999997914989212 | 0.999997914989212 | CTF1/PARP14/PARP9/FGFR3/KIT | 5 | FALSE | FALSE |
| robust_up | BP | GO:0008209 | androgen metabolic process | 5/1235 | 15/10880 | 0.0211796291857169 | 0.999997914989212 | 0.999997914989212 | CHST10/ESR1/HSD17B8/INHBA/SRD5A1 | 5 | FALSE | FALSE |
| robust_up | BP | GO:0009125 | nucleoside monophosphate catabolic process | 5/1235 | 15/10880 | 0.0211796291857169 | 0.999997914989212 | 0.999997914989212 | HPRT1/DNPH1/TYMP/NT5M/NT5E | 5 | FALSE | FALSE |
| robust_up | BP | GO:0010996 | response to auditory stimulus | 5/1235 | 15/10880 | 0.0211796291857169 | 0.999997914989212 | 0.999997914989212 | MDK/XPC/KIAA0319L/PTN/SLITRK6 | 5 | FALSE | FALSE |
| robust_up | BP | GO:1902430 | negative regulation of amyloid-beta formation | 5/1235 | 15/10880 | 0.0211796291857169 | 0.999997914989212 | 0.999997914989212 | SORL1/CLU/GGA3/PIN1/BIN1 | 5 | FALSE | FALSE |
| robust_up | BP | GO:0050871 | positive regulation of B cell activation | 12/1235 | 56/10880 | 0.0212704754689467 | 0.999997914989212 | 0.999997914989212 | TNFRSF4/INPP5D/PTPRC/AKIRIN2/KMT5C/MSH2/PMS2/ | 12 | FALSE | FALSE |
| robust_up | BP | GO:0006289 | nucleotide-excision repair | 15/1235 | 76/10880 | 0.0222897020771666 | 0.999997914989212 | 0.999997914989212 | RAD52/PNKP/RPA1/MNAT1/HMGN1/CETN2/XPC/GTF2H | 15 | FALSE | FALSE |
| robust_up | BP | GO:0015986 | proton motive force-driven ATP synthesis | 11/1235 | 50/10880 | 0.0223063863106653 | 0.999997914989212 | 0.999997914989212 | NDUFB8/NDUFV3/NDUFB5/MT-ND4L/DNAJC30/NDUFB | 11 | FALSE | FALSE |
| robust_up | BP | GO:0008340 | determination of adult lifespan | 7/1235 | 26/10880 | 0.0225595143085509 | 0.999997914989212 | 0.999997914989212 | INPP5D/B4GALNT1/SOD1/MFSD8/MSH2/SGSH/BBC3 | 7 | FALSE | FALSE |
| robust_up | BP | GO:0019359 | nicotinamide nucleotide biosynthetic process | 6/1235 | 21/10880 | 0.025573396460593 | 0.999997914989212 | 0.999997914989212 | NMNAT1/PARP9/NADK2/QPRT/PARP10/NAXD | 6 | FALSE | FALSE |
| robust_up | BP | GO:0019363 | pyridine nucleotide biosynthetic process | 6/1235 | 21/10880 | 0.025573396460593 | 0.999997914989212 | 0.999997914989212 | NMNAT1/PARP9/NADK2/QPRT/PARP10/NAXD | 6 | FALSE | FALSE |
| robust_up | BP | GO:0010569 | regulation of double-strand break repair via homologou | 13/1235 | 64/10880 | 0.0257512789525474 | 0.999997914989212 | 0.999997914989212 | HELB/MEAF6/MAGEF1/RECQL5/WDR48/C1QBP/RUVBL1 | 13 | FALSE | FALSE |
| robust_up | BP | GO:0060761 | negative regulation of response to cytokine stimulus | 13/1235 | 64/10880 | 0.0257512789525474 | 0.999997914989212 | 0.999997914989212 | APOA1/ISG15/SMIM30/NLRC5/OAS3/PARP14/PTPRC/OA | 13 | FALSE | FALSE |
| robust_up | BP | GO:0072329 | monocarboxylic acid catabolic process | 18/1235 | 98/10880 | 0.0261851791214854 | 0.999997914989212 | 0.999997914989212 | TYSND1/EHHADH/ACADM/CRAT/PCCB/AIG1/IVD/ETFA/S | 18 | FALSE | FALSE |
| robust_up | BP | GO:0007005 | mitochondrion organization | 52/1235 | 352/10880 | 0.0274270934412865 | 0.999997914989212 | 0.999997914989212 | ATPAF1/TMEM242/BAX/COX7A2L/USP30/APOO/NDUFA | 52 | FALSE | FALSE |
| robust_up | BP | GO:0007281 | germ cell development | 32/1235 | 200/10880 | 0.0279835852037799 | 0.999997914989212 | 0.999997914989212 | JAM3/BAX/TTLL1/TUBA8/BBS2/DYNLL1/VDAC3/PRDM1/ | 32 | FALSE | FALSE |
| robust_up | BP | GO:0072522 | purine-containing compound biosynthetic process | 32/1235 | 200/10880 | 0.0279835852037799 | 0.999997914989212 | 0.999997914989212 | HSD17B12/NPPA/HPRT1/NDUFB8/PPCS/NDUFV3/NMNA | 32 | TRUE | FALSE |
| robust_up | BP | GO:0071359 | cellular response to dsRNA | 5/1235 | 16/10880 | 0.0279955366414459 | 0.999997914989212 | 0.999997914989212 | OAS3/OAS1/IFIT1/ZCCHC3/IFIH1 | 5 | FALSE | FALSE |
| robust_up | BP | GO:1902992 | negative regulation of amyloid precursor protein catabo | 5/1235 | 16/10880 | 0.0279955366414459 | 0.999997914989212 | 0.999997914989212 | SORL1/CLU/GGA3/PIN1/BIN1 | 5 | FALSE | FALSE |
| robust_up | BP | GO:0009062 | fatty acid catabolic process | 16/1235 | 85/10880 | 0.0282370770625466 | 0.999997914989212 | 0.999997914989212 | TYSND1/EHHADH/ACADM/CRAT/PCCB/AIG1/IVD/ETFA/S | 16 | FALSE | FALSE |
| robust_up | BP | GO:0016446 | somatic hypermutation of immunoglobulin genes | 4/1235 | 11/10880 | 0.0283191676767286 | 0.999997914989212 | 0.999997914989212 | UNG/MSH2/PMS2/HMCES | 4 | FALSE | FALSE |
| robust_up | BP | GO:0030540 | female genitalia development | 4/1235 | 11/10880 | 0.0283191676767286 | 0.999997914989212 | 0.999997914989212 | BAX/ESR1/BAK1/SRD5A1 | 4 | FALSE | FALSE |
| robust_up | BP | GO:0033539 | fatty acid beta-oxidation using acyl-CoA dehydrogenase | 4/1235 | 11/10880 | 0.0283191676767286 | 0.999997914989212 | 0.999997914989212 | ACADM/IVD/ETFA/ETFB | 4 | FALSE | FALSE |
| robust_up | BP | GO:0075522 | IRES-dependent viral translational initiation | 4/1235 | 11/10880 | 0.0283191676767286 | 0.999997914989212 | 0.999997914989212 | PCBP2/EIF2D/DENR/MCTS1 | 4 | FALSE | FALSE |
| robust_up | BP | GO:0000725 | recombinational repair | 25/1235 | 150/10880 | 0.0311590978455712 | 0.999997914989212 | 0.999997914989212 | SWI5/HELB/MEAF6/RECQL/RAD52/MAGEF1/RECQL5/R | 25 | FALSE | FALSE |
| robust_up | BP | GO:0002714 | positive regulation of B cell mediated immunity | 6/1235 | 22/10880 | 0.0318841723276873 | 0.999997914989212 | 0.999997914989212 | PTPRC/KMT5C/MSH2/PMS2/PAXIP1/HMCES | 6 | FALSE | FALSE |
| robust_up | BP | GO:0002891 | positive regulation of immunoglobulin mediated immun | 6/1235 | 22/10880 | 0.0318841723276873 | 0.999997914989212 | 0.999997914989212 | PTPRC/KMT5C/MSH2/PMS2/PAXIP1/HMCES | 6 | FALSE | FALSE |
| robust_up | BP | GO:0010667 | negative regulation of cardiac muscle cell apoptotic proc | 6/1235 | 22/10880 | 0.0318841723276873 | 0.999997914989212 | 0.999997914989212 | MYOCD/MDK/SIRT4/NOL3/HAND2/SIRT5 | 6 | FALSE | FALSE |
| robust_up | BP | GO:0034249 | negative regulation of amide metabolic process | 6/1235 | 22/10880 | 0.0318841723276873 | 0.999997914989212 | 0.999997914989212 | SORL1/CLU/SIRT4/GGA3/PIN1/BIN1 | 6 | FALSE | FALSE |
| robust_up | BP | GO:2001032 | regulation of double-strand break repair via nonhomolog | 6/1235 | 22/10880 | 0.0318841723276873 | 0.999997914989212 | 0.999997914989212 | PARP3/PNKP/SETMAR/KMT5C/NUDT16L1/USP51 | 6 | FALSE | FALSE |
| robust_up | BP | GO:0006414 | translational elongation | 13/1235 | 66/10880 | 0.0324577333013889 | 0.999997914989212 | 0.999997914989212 | SEPSECS/DIO2/TRIP4/SMYD5/RCHY1/METTL18/CDK5RA | 13 | FALSE | FALSE |
| robust_up | BP | GO:0007019 | microtubule depolymerization | 8/1235 | 34/10880 | 0.0331899780966577 | 0.999997914989212 | 0.999997914989212 | KIF24/STMN1/MID1/CIB1/ARHGEF2/BBOF1/CCSAP/SPEC | 8 | FALSE | FALSE |
| robust_up | BP | GO:0045910 | negative regulation of DNA recombination | 7/1235 | 28/10880 | 0.0332604175629308 | 0.999997914989212 | 0.999997914989212 | HELB/PARP3/MAGEF1/RECQL5/C1QBP/PRMT1/MSH2 | 7 | FALSE | FALSE |
| robust_up | BP | GO:0050730 | regulation of peptidyl-tyrosine phosphorylation | 11/1235 | 53/10880 | 0.0332937782591957 | 0.999997914989212 | 0.999997914989212 | UNC119/CTF1/PARP14/PARP9/SRCIN1/EPHA7/FGFR3/A[illegible] | 11 | FALSE | FALSE |
| robust_up | BP | GO:0044774 | mitotic DNA integrity checkpoint signaling | 12/1235 | 60/10880 | 0.0350301279497024 | 0.999997914989212 | 0.999997914989212 | CCND1/BRSK1/RPS27L/XPC/IER3/SYF2/CDK5RAP3/SET | 12 | FALSE | FALSE |

| set | ONTOLOGY | ID | Description | GeneRatio | BgRatio | pvalue | p.adjust | qvalue | geneID | Count | contains_NPPA | contains_NPPB |
|---|---|---|---|---|---|---|---|---|---|---|---|---|
| robust_up | BP | GO:0009163 | nucleoside biosynthetic process | 5/1235 | 17/10880 | 0.0360545023297736 | 0.999997914989212 | 0.999997914989212 | HPRT1/DNPH1/ADA2/NT5E/MTAP | 5 | FALSE | FALSE |
| robust_up | BP | GO:0032781 | positive regulation of ATP-dependent activity | 5/1235 | 17/10880 | 0.0360545023297736 | 0.999997914989212 | 0.999997914989212 | GABARAPL2/CHTOP/SETMAR/DNAJB2/TNNT3 | 5 | FALSE | FALSE |
| robust_up | BP | GO:0034404 | nucleobase-containing small molecule biosynthetic proc | 5/1235 | 17/10880 | 0.0360545023297736 | 0.999997914989212 | 0.999997914989212 | HPRT1/DNPH1/ADA2/NT5E/MTAP | 5 | FALSE | FALSE |
| robust_up | BP | GO:2001026 | regulation of endothelial cell chemotaxis | 5/1235 | 17/10880 | 0.0360545023297736 | 0.999997914989212 | 0.999997914989212 | SEMA5A/HSPB1/SMOC2/FGF1/LGMN | 5 | FALSE | FALSE |
| robust_up | BP | GO:0007006 | mitochondrial membrane organization | 18/1235 | 102/10880 | 0.0374894450930655 | 0.999997914989212 | 0.999997914989212 | BAX/APOO/GHITM/COX18/TIMM29/IER3/MTX2/ZNF2 | 18 | FALSE | FALSE |
| robust_up | BP | GO:0002566 | somatic diversification of immune receptors via somatic | 4/1235 | 12/10880 | 0.0387491911024438 | 0.999997914989212 | 0.999997914989212 | UNG/MSH2/PMS2/HMCES | 4 | FALSE | FALSE |
| robust_up | BP | GO:0006595 | polyamine metabolic process | 4/1235 | 12/10880 | 0.0387491911024438 | 0.999997914989212 | 0.999997914989212 | ODC1/OAZ2/SMS/AZIN2 | 4 | FALSE | FALSE |
| robust_up | BP | GO:2001034 | positive regulation of double-strand break repair via n | 4/1235 | 12/10880 | 0.0387491911024438 | 0.999997914989212 | 0.999997914989212 | PARP3/PNKP/SETMAR/KMT5C | 4 | FALSE | FALSE |
| robust_up | BP | GO:0031111 | negative regulation of microtubule polymerization or de | 8/1235 | 35/10880 | 0.0388959002177183 | 0.999997914989212 | 0.999997914989212 | STMN1/MID1/EML2/CIB1/ARHGEF2/BBOF1/SNCA/SPECC | 8 | FALSE | FALSE |
| robust_up | BP | GO:0060119 | inner ear receptor cell development | 8/1235 | 35/10880 | 0.0388959002177183 | 0.999997914989212 | 0.999997914989212 | TTC8/MKS1/SOD1/FZD2/SLITRK6/IFT20/ELMOD3/CTHRC | 8 | FALSE | FALSE |
| robust_up | BP | GO:0060338 | regulation of type I interferon-mediated signaling pathw | 8/1235 | 35/10880 | 0.0388959002177183 | 0.999997914989212 | 0.999997914989212 | ISG15/SMIM30/NLRC5/OAS3/OAS1/STAT2/IRF7/USP18 | 8 | FALSE | FALSE |
| robust_up | BP | GO:0001736 | establishment of planar polarity | 6/1235 | 23/10880 | 0.0391266616721312 | 0.999997914989212 | 0.999997914989212 | BRSK1/TTC8/NPHP1/ASTN2/IFT20/CTHRC1 | 6 | FALSE | FALSE |
| robust_up | BP | GO:0006858 | extracellular transport | 6/1235 | 23/10880 | 0.0391266616721312 | 0.999997914989212 | 0.999997914989212 | TTLL1/DPCD/CCDC40/STK36/NME5/NPHP3 | 6 | FALSE | FALSE |
| robust_up | BP | GO:0007164 | establishment of tissue polarity | 6/1235 | 23/10880 | 0.0391266616721312 | 0.999997914989212 | 0.999997914989212 | BRSK1/TTC8/NPHP1/ASTN2/IFT20/CTHRC1 | 6 | FALSE | FALSE |
| robust_up | BP | GO:0019081 | viral translation | 6/1235 | 23/10880 | 0.0391266616721312 | 0.999997914989212 | 0.999997914989212 | PCBP2/EIF2D/DENR/OAZ2/IFIT1/MCTS1 | 6 | FALSE | FALSE |
| robust_up | BP | GO:0039529 | RIG-I signaling pathway | 6/1235 | 23/10880 | 0.0391266616721312 | 0.999997914989212 | 0.999997914989212 | NLRX1/OAS3/DDX60/C1QBP/ZCCHC3/DHX58 | 6 | FALSE | FALSE |
| robust_up | BP | GO:0072525 | pyridine-containing compound biosynthetic process | 6/1235 | 23/10880 | 0.0391266616721312 | 0.999997914989212 | 0.999997914989212 | NMNAT1/PARP9/NADK2/QPRT/PARP10/NAXD | 6 | FALSE | FALSE |
| robust_up | BP | GO:0000724 | double-strand break repair via homologous recombinati | 24/1235 | 146/10880 | 0.039433492785017 | 0.999997914989212 | 0.999997914989212 | SWI5/HELB/MEAF6/RECQL/RAD52/MAGEF1/RECQL5/R | 24 | FALSE | FALSE |
| robust_up | BP | GO:2000779 | regulation of double-strand break repair | 20/1235 | 117/10880 | 0.0397420903878811 | 0.999997914989212 | 0.999997914989212 | HELB/MEAF6/PARP3/MAGEF1/PNKP/RECQL5/WDR48/C | 20 | FALSE | FALSE |
| robust_up | BP | GO:0000226 | microtubule cytoskeleton organization | 66/1235 | 471/10880 | 0.0397808317006327 | 0.999997914989212 | 0.999997914989212 | MZT1/LRRC49/SKA2/KATNAL2/BRSK1/MAP6/TTLL1/BIC | 66 | FALSE | FALSE |
| robust_up | BP | GO:0002562 | somatic diversification of immune receptors via germline | 10/1235 | 48/10880 | 0.040354777855085 | 0.999997914989212 | 0.999997914989212 | UNG/PARP3/PTPRC/KMT5C/MSH2/PMS2/HMGB2/PAXIP | 10 | FALSE | FALSE |
| robust_up | BP | GO:0016444 | somatic cell DNA recombination | 10/1235 | 48/10880 | 0.040354777855085 | 0.999997914989212 | 0.999997914989212 | UNG/PARP3/PTPRC/KMT5C/MSH2/PMS2/HMGB2/PAXIP | 10 | FALSE | FALSE |
| robust_up | BP | GO:0170040 | proteinogenic amino acid catabolic process | 10/1235 | 48/10880 | 0.040354777855085 | 0.999997914989212 | 0.999997914989212 | SDSL/DDO/ALDH4A1/NOS1/IVD/QDPR/ADHFE1/FAH/HI | 10 | FALSE | FALSE |
| robust_up | BP | GO:0007018 | microtubule-based movement | 39/1235 | 260/10880 | 0.0415214497979398 | 0.999997914989212 | 0.999997914989212 | KIF13A/HSPB1/TTLL1/BICD1/DPCD/BBS2/DYNLL1/VDAC3 | 39 | FALSE | FALSE |
| robust_up | BP | GO:0002637 | regulation of immunoglobulin production | 9/1235 | 42/10880 | 0.0429311157458491 | 0.999997914989212 | 0.999997914989212 | TNFRSF4/PARP3/PTPRC/KMT5C/MSH2/PMS2/TRAF2/PA | 9 | FALSE | FALSE |
| robust_up | BP | GO:0016447 | somatic recombination of immunoglobulin gene segmen | 9/1235 | 42/10880 | 0.0429311157458491 | 0.999997914989212 | 0.999997914989212 | UNG/PARP3/PTPRC/KMT5C/MSH2/PMS2/PAXIP1/HMCE | 9 | FALSE | FALSE |
| robust_up | BP | GO:0044458 | motile cilium assembly | 9/1235 | 42/10880 | 0.0429311157458491 | 0.999997914989212 | 0.999997914989212 | TTLL1/BBS2/DYNLL1/VDAC3/ZMYND12/CCDC40/MKS1/ | 9 | FALSE | FALSE |
| robust_up | BP | GO:0010821 | regulation of mitochondrion organization | 18/1235 | 104/10880 | 0.0443193530383678 | 0.999997914989212 | 0.999997914989212 | BAX/GHITM/IFI6/SIRT7/STAT2/MIEF2/CLU/IER3/PSM | 18 | FALSE | FALSE |
| robust_up | BP | GO:0030258 | lipid modification | 22/1235 | 133/10880 | 0.0443756828549345 | 0.999997914989212 | 0.999997914989212 | TYSND1/EHHADH/DGKE/ACADM/INPP5D/CRAT/FMO4/I | 22 | FALSE | FALSE |
| robust_up | BP | GO:0034340 | response to type I interferon | 13/1235 | 69/10880 | 0.0447477143678691 | 0.999997914989212 | 0.999997914989212 | ISG15/SMIM30/NLRC5/OAS3/OAS1/OAS2/IFIT1/STAT2/I | 13 | FALSE | FALSE |
| robust_up | BP | GO:0002204 | somatic recombination of immunoglobulin genes involv | 8/1235 | 36/10880 | 0.0452213450033756 | 0.999997914989212 | 0.999997914989212 | UNG/PARP3/PTPRC/KMT5C/MSH2/PMS2/PAXIP1/HMCE | 8 | FALSE | FALSE |
| robust_up | BP | GO:0002208 | somatic diversification of immunoglobulins involved in | 8/1235 | 36/10880 | 0.0452213450033756 | 0.999997914989212 | 0.999997914989212 | UNG/PARP3/PTPRC/KMT5C/MSH2/PMS2/PAXIP1/HMCE | 8 | FALSE | FALSE |
| robust_up | BP | GO:0045071 | negative regulation of viral genome replication | 8/1235 | 36/10880 | 0.0452213450033756 | 0.999997914989212 | 0.999997914989212 | ISG15/OAS3/OAS1/OAS2/IFIT1/MX1/IFIH1/RSAD2 | 8 | FALSE | FALSE |
| robust_up | BP | GO:0045190 | isotype switching | 8/1235 | 36/10880 | 0.0452213450033756 | 0.999997914989212 | 0.999997914989212 | UNG/PARP3/PTPRC/KMT5C/MSH2/PMS2/PAXIP1/HMCE | 8 | FALSE | FALSE |
| robust_up | BP | GO:0050864 | regulation of B cell activation | 15/1235 | 83/10880 | 0.0453157120228184 | 0.999997914989212 | 0.999997914989212 | HMGB3/TNFRSF4/PARP3/INPP5D/PTPRC/AKIRIN2/KMT | 15 | FALSE | FALSE |
| robust_up | BP | GO:0001562 | response to protozoan | 5/1235 | 18/10880 | 0.0453998756866606 | 0.999997914989212 | 0.999997914989212 | SPN/GBP1/TSPAN32/CCDC88B/IER3 | 5 | FALSE | FALSE |
| robust_up | BP | GO:0009435 | NAD+ biosynthetic process | 5/1235 | 18/10880 | 0.0453998756866606 | 0.999997914989212 | 0.999997914989212 | NMNAT1/PARP9/QPRT/PARP10/NAXD | 5 | FALSE | FALSE |
| robust_up | BP | GO:0039535 | regulation of RIG-I signaling pathway | 5/1235 | 18/10880 | 0.0453998756866606 | 0.999997914989212 | 0.999997914989212 | NLRX1/DDX60/C1QBP/ZCCHC3/DHX58 | 5 | FALSE | FALSE |
| robust_up | BP | GO:2000042 | negative regulation of double-strand break repair via | 5/1235 | 18/10880 | 0.0453998756866606 | 0.999997914989212 | 0.999997914989212 | HELB/MAGEF1/RECQL5/C1QBP/PRMT1 | 5 | FALSE | FALSE |
| robust_up | BP | GO:0010212 | response to ionizing radiation | 20/1235 | 119/10880 | 0.0463491642847642 | 0.999997914989212 | 0.999997914989212 | BAX/CCND1/SWI5/FBXO4/PTPRC/RHNO1/CCND2/GADD | 20 | FALSE | FALSE |
| robust_up | BP | GO:0002639 | positive regulation of immunoglobulin production | 7/1235 | 30/10880 | 0.0468904669507342 | 0.999997914989212 | 0.999997914989212 | TNFRSF4/PTPRC/KMT5C/MSH2/PMS2/PAXIP1/HMCES | 7 | FALSE | FALSE |
| robust_up | BP | GO:0043462 | regulation of ATP-dependent activity | 7/1235 | 30/10880 | 0.0468904669507342 | 0.999997914989212 | 0.999997914989212 | TNNI3/GABARAPL2/PAM16/CHTOP/SETMAR/DNAJB2/T | 7 | FALSE | FALSE |
| robust_up | BP | GO:0009309 | amine biosynthetic process | 6/1235 | 24/10880 | 0.0473333783341468 | 0.999997914989212 | 0.999997914989212 | ODC1/OAZ2/SMS/HAND2/SNCA/AZIN2 | 6 | FALSE | FALSE |
| robust_up | BP | GO:0042401 | biogenic amine biosynthetic process | 6/1235 | 24/10880 | 0.0473333783341468 | 0.999997914989212 | 0.999997914989212 | ODC1/OAZ2/SMS/HAND2/SNCA/AZIN2 | 6 | FALSE | FALSE |
| robust_up | BP | GO:0060122 | inner ear receptor cell stereocilium organization | 6/1235 | 24/10880 | 0.0473333783341468 | 0.999997914989212 | 0.999997914989212 | TTC8/MKS1/SOD1/IFT20/ELMOD3/CTHRC1 | 6 | FALSE | FALSE |
| robust_up | BP | GO:1901606 | alpha-amino acid catabolic process | 11/1235 | 56/10880 | 0.0476431478660202 | 0.999997914989212 | 0.999997914989212 | SDSL/DDO/ALDH4A1/NOS1/IVD/HYKK/QDPR/ADHFE1/F | 11 | FALSE | FALSE |
| robust_up | BP | GO:0014015 | positive regulation of gliogenesis | 9/1235 | 43/10880 | 0.0490453525148823 | 0.999997914989212 | 0.999997914989212 | IL34/GFAP/ATXN1/TENM4/CLCN2/MDK/VEGFC/PTN/BIN | 9 | FALSE | FALSE |
| robust_up | BP | GO:0032481 | positive regulation of type I interferon production | 13/1235 | 70/10880 | 0.0494811763197708 | 0.999997914989212 | 0.999997914989212 | ISG15/OAS3/XAF1/OAS1/OAS2/GAPDH/ZCCHC3/IRF7/R | 13 | FALSE | FALSE |
| robust_up | BP | GO:0002523 | leukocyte migration involved in inflammatory response | 4/1235 | 13/10880 | 0.0510807008256209 | 0.999997914989212 | 0.999997914989212 | JAM3/ADAM8/MDK/PTN | 4 | FALSE | FALSE |
| robust_up | BP | GO:0009065 | glutamine family amino acid catabolic process | 4/1235 | 13/10880 | 0.0510807008256209 | 0.999997914989212 | 0.999997914989212 | ALDH4A1/NOS1/ADHFE1/FAH | 4 | FALSE | FALSE |
| robust_up | BP | GO:0035234 | ectopic germ cell programmed cell death | 4/1235 | 13/10880 | 0.0510807008256209 | 0.999997914989212 | 0.999997914989212 | BAX/SOD1/MAEL/KIT | 4 | FALSE | FALSE |
| robust_up | BP | GO:0046459 | short-chain fatty acid metabolic process | 4/1235 | 13/10880 | 0.0510807008256209 | 0.999997914989212 | 0.999997914989212 | TYRP1/CRAT/PCCB/PHYH | 4 | FALSE | FALSE |
| robust_up | BP | GO:0002381 | immunoglobulin production involved in immunoglobuli | 8/1235 | 37/10880 | 0.052185135213541 | 0.999997914989212 | 0.999997914989212 | UNG/PARP3/PTPRC/KMT5C/MSH2/PMS2/PAXIP1/HMCE | 8 | FALSE | FALSE |
| robust_up | BP | GO:0006805 | xenobiotic metabolic process | 11/1235 | 57/10880 | 0.0532365036236179 | 0.999997914989212 | 0.999997914989212 | CYB5B/NOS1/FMO4/GUK1/ACAA1/CYP2R1/RBBP9/CRYZ | 11 | FALSE | FALSE |
| robust_up | BP | GO:0031109 | microtubule polymerization or depolymerization | 20/1235 | 121/10880 | 0.0537117124782758 | 0.999997914989212 | 0.999997914989212 | MZT1/LRRC49/SKA2/TTLL1/SLAIN1/MAPRE3/PAK1/KIF | 20 | FALSE | FALSE |
| robust_up | BP | GO:0016064 | immunoglobulin mediated immune response | 14/1235 | 78/10880 | 0.0545310397986534 | 0.999997914989212 | 0.999997914989212 | UNG/PARP3/INPP5D/PTPRC/C1QBP/CLU/IRF7/CSF2RB/ | 14 | FALSE | FALSE |
| robust_up | BP | GO:0019724 | B cell mediated immunity | 14/1235 | 78/10880 | 0.0545310397986534 | 0.999997914989212 | 0.999997914989212 | UNG/PARP3/INPP5D/PTPRC/C1QBP/CLU/IRF7/CSF2RB/ | 14 | FALSE | FALSE |
| robust_up | BP | GO:0045824 | negative regulation of innate immune response | 14/1235 | 78/10880 | 0.0545310397986534 | 0.999997914989212 | 0.999997914989212 | NLRX1/ISG15/INPP5D/SMIM30/NLRC5/OAS3/PARP14/O | 14 | FALSE | FALSE |
| robust_up | BP | GO:0045648 | positive regulation of erythrocyte differentiation | 7/1235 | 31/10880 | 0.054866584011985 | 0.999997914989212 | 0.999997914989212 | ISG15/INPP5D/ANKRD54/ACVR2A/PRMT1/INHBA/HMGB | 7 | FALSE | FALSE |
| robust_up | BP | GO:0045652 | regulation of megakaryocyte differentiation | 5/1235 | 19/10880 | 0.0560547370060944 | 0.999997914989212 | 0.999997914989212 | MTURN/PRMT1/CIB1/MEF2C/HMGB2 | 5 | FALSE | FALSE |
| robust_up | BP | GO:0090200 | positive regulation of release of cytochrome c from mit | 5/1235 | 19/10880 | 0.0560547370060944 | 0.999997914989212 | 0.999997914989212 | BAX/BAK1/BBC3/MOAP1/CASP6 | 5 | FALSE | FALSE |
| robust_up | BP | GO:2000050 | regulation of non-canonical Wnt signaling pathway | 5/1235 | 19/10880 | 0.0560547370060944 | 0.999997914989212 | 0.999997914989212 | DACT1/SFRP4/MKS1/IFT80/NPHP3 | 5 | FALSE | FALSE |

| set | ONTOLOGY | ID | Description | GeneRatio | BgRatio | pvalue | p.adjust | qvalue | geneID | Count | contains_NPPA | contains_NPPB |
|---|---|---|---|---|---|---|---|---|---|---|---|---|
| robust_up | BP | GO:0000079 | regulation of cyclin-dependent protein serine/threonine | 6/1235 | 25/10880 | 0.0565261869256866 | 0.999997914989212 | 0.999997914989212 | CDC25A/GADD45A/PSMD10/CDK5RAP3/MEN1/DIRAS3 | 6 | FALSE | FALSE |
| robust_up | BP | GO:0010664 | negative regulation of striated muscle cell apoptotic pro | 6/1235 | 25/10880 | 0.0565261869256866 | 0.999997914989212 | 0.999997914989212 | MYOCD/MDK/SIRT4/NOL3/HAND2/SIRT5 | 6 | FALSE | FALSE |
| robust_up | BP | GO:0045687 | positive regulation of glial cell differentiation | 6/1235 | 25/10880 | 0.0565261869256866 | 0.999997914989212 | 0.999997914989212 | IL34/TENM4/CLCN2/MDK/PTN/BIN1 | 6 | FALSE | FALSE |
| robust_up | BP | GO:0061484 | hematopoietic stem cell homeostasis | 6/1235 | 25/10880 | 0.0565261869256866 | 0.999997914989212 | 0.999997914989212 | EXT1/OCIAD1/NLE1/GPRASP2/ARMCX1/ZNHIT1 | 6 | FALSE | FALSE |
| robust_up | BP | GO:0031570 | DNA integrity checkpoint signaling | 17/1235 | 100/10880 | 0.057275545727027 | 0.999997914989212 | 0.999997914989212 | CCND1/BRSK1/FBXO4/RPS27L/TIPRL/PARP9/RHNO1/XP | 17 | FALSE | FALSE |
| robust_up | BP | GO:0170035 | L-amino acid catabolic process | 10/1235 | 51/10880 | 0.0579485406602824 | 0.999997914989212 | 0.999997914989212 | SDSL/DDO/ALDH4A1/NOS1/IVD/QDPR/ADHFE1/FAH/HI | 10 | FALSE | FALSE |
| robust_up | BP | GO:0008637 | apoptotic mitochondrial changes | 16/1235 | 93/10880 | 0.0582556664662436 | 0.999997914989212 | 0.999997914989212 | BAX/GHITM/IFIT2/IFI6/CLU/IER3/PSMD10/ZNF205/C | 16 | FALSE | FALSE |
| robust_up | BP | GO:0033108 | mitochondrial respiratory chain complex assembly | 15/1235 | 86/10880 | 0.0590686719283925 | 0.999997914989212 | 0.999997914989212 | ATPAF1/TMEM242/COX7A2L/NDUFAF8/DMAC2/COX18/ | 15 | FALSE | FALSE |
| robust_up | BP | GO:0044773 | mitotic DNA damage checkpoint signaling | 11/1235 | 58/10880 | 0.059252779932895 | 0.999997914989212 | 0.999997914989212 | CCND1/BRSK1/RPS27L/XPC/IER3/SYF2/CDK5RAP3/MSH | 11 | FALSE | FALSE |
| robust_up | BP | GO:0071357 | cellular response to type I interferon | 12/1235 | 65/10880 | 0.059863608749319 | 0.999997914989212 | 0.999997914989212 | ISG15/SMIM30/NLRC5/OAS3/OAS1/OAS2/IFIT1/STAT2/I | 12 | FALSE | FALSE |
| robust_up | BP | GO:0045646 | regulation of erythrocyte differentiation | 9/1235 | 45/10880 | 0.0629284708883771 | 0.999997914989212 | 0.999997914989212 | ISG15/INPP5D/ANKRD54/B2M/ACVR2A/PRMT1/INHBA | 9 | FALSE | FALSE |
| robust_up | BP | GO:0008206 | bile acid metabolic process | 7/1235 | 32/10880 | 0.063637474931462 | 0.999997914989212 | 0.999997914989212 | OSBPL7/ACAA1/HSD3B7/ACOX2/ARV1/SCP2/KIT | 7 | FALSE | FALSE |
| robust_up | BP | GO:0010665 | regulation of cardiac muscle cell apoptotic process | 7/1235 | 32/10880 | 0.063637474931462 | 0.999997914989212 | 0.999997914989212 | MYOCD/MDK/SIRT4/CAMK2A/NOL3/HAND2/SIRT5 | 7 | FALSE | FALSE |
| robust_up | BP | GO:0046329 | negative regulation of JNK cascade | 7/1235 | 32/10880 | 0.063637474931462 | 0.999997914989212 | 0.999997914989212 | RGS2/NPPA/DACT1/HDAC3/PRMT1/MEN1/DUSP19 | 7 | TRUE | FALSE |
| robust_up | BP | GO:0072344 | rescue of stalled ribosome | 7/1235 | 32/10880 | 0.063637474931462 | 0.999997914989212 | 0.999997914989212 | TRIP4/RCHY1/CDK5RAP3/PTRH1/ELAC1/USP21/RNF25 | 7 | FALSE | FALSE |
| robust_up | BP | GO:0003341 | cilium movement | 15/1235 | 87/10880 | 0.0642236663332271 | 0.999997914989212 | 0.999997914989212 | TTLL1/DPCD/BBS2/VDAC3/ZMYND12/CCDC40/KIAA0319 | 15 | FALSE | FALSE |
| robust_up | BP | GO:1905515 | non-motile cilium assembly | 10/1235 | 52/10880 | 0.0647748804837175 | 0.999997914989212 | 0.999997914989212 | BBS10/BBS2/TTC8/MKS1/WRAP73/GORAB/TMEM17/IF | 10 | FALSE | FALSE |
| robust_up | BP | GO:0045471 | response to ethanol | 14/1235 | 80/10880 | 0.0651043609929462 | 0.999997914989212 | 0.999997914989212 | RGS2/CCND1/FECH/NR0B2/RGS4/SOD1/TP53INP1/PEN | 14 | FALSE | FALSE |
| robust_up | BP | GO:0038065 | collagen-activated signaling pathway | 4/1235 | 14/10880 | 0.065295696316584 | 0.999997914989212 | 0.999997914989212 | TSPAN9/COL4A5/COL4A6/ITGA2 | 4 | FALSE | FALSE |
| robust_up | BP | GO:0042178 | xenobiotic catabolic process | 4/1235 | 14/10880 | 0.065295696316584 | 0.999997914989212 | 0.999997914989212 | NOS1/FMO4/ACAA1/CRYZ | 4 | FALSE | FALSE |
| robust_up | BP | GO:0051953 | negative regulation of amine transport | 4/1235 | 14/10880 | 0.065295696316584 | 0.999997914989212 | 0.999997914989212 | RGS2/RGS4/SLC43A2/SNCA | 4 | FALSE | FALSE |
| robust_up | BP | GO:0061436 | establishment of skin barrier | 4/1235 | 14/10880 | 0.065295696316584 | 0.999997914989212 | 0.999997914989212 | STMN1/HDAC3/TMEM79/CYP26B1 | 4 | FALSE | FALSE |
| robust_up | BP | GO:2000725 | regulation of cardiac muscle cell differentiation | 4/1235 | 14/10880 | 0.065295696316584 | 0.999997914989212 | 0.999997914989212 | MYOCD/HDAC3/FZD7/MEF2C | 4 | FALSE | FALSE |
| robust_up | BP | GO:2001028 | positive regulation of endothelial cell chemotaxis | 4/1235 | 14/10880 | 0.065295696316584 | 0.999997914989212 | 0.999997914989212 | SEMA5A/HSPB1/SMOC2/LGMN | 4 | FALSE | FALSE |
| robust_up | BP | GO:0043330 | response to exogenous dsRNA | 6/1235 | 26/10880 | 0.0667161887108272 | 0.999997914989212 | 0.999997914989212 | OAS3/OAS1/IFIT1/ZCCHC3/SLC22A4/IFIH1 | 6 | FALSE | FALSE |
| robust_up | BP | GO:2000780 | negative regulation of double-strand break repair | 6/1235 | 26/10880 | 0.0667161887108272 | 0.999997914989212 | 0.999997914989212 | HELB/MAGEF1/RECQL5/C1QBP/PRMT1/NUDT16L1 | 6 | FALSE | FALSE |
| robust_up | BP | GO:0006631 | fatty acid metabolic process | 40/1235 | 278/10880 | 0.0674757253865242 | 0.999997914989212 | 0.999997914989212 | TYRP1/HSD17B12/TYSND1/EHHADH/ACOT1/ACADM/CR | 40 | FALSE | FALSE |
| robust_up | BP | GO:0050901 | leukocyte tethering or rolling | 5/1235 | 20/10880 | 0.0680224650727663 | 0.999997914989212 | 0.999997914989212 | SELL/PODXL2/EXT1/SPN/ITGA4 | 5 | FALSE | FALSE |
| robust_up | BP | GO:0060632 | regulation of microtubule-based movement | 5/1235 | 20/10880 | 0.0680224650727663 | 0.999997914989212 | 0.999997914989212 | BBS2/FNTB/CCDC40/CFAP20/KIF9 | 5 | FALSE | FALSE |
| robust_up | BP | GO:0001959 | regulation of cytokine-mediated signaling pathway | 21/1235 | 132/10880 | 0.0686836816166222 | 0.999997914989212 | 0.999997914989212 | EXT1/APOA1/ISG15/SMIM30/NLRC5/OAS3/PARP14/PTP | 21 | FALSE | FALSE |
| robust_up | BP | GO:0042113 | B cell activation | 26/1235 | 170/10880 | 0.0695567712481688 | 0.999997914989212 | 0.999997914989212 | HDAC9/BAX/UNG/HMGB3/TNFRSF4/PARP3/RABL3/INPP | 26 | FALSE | FALSE |
| robust_up | BP | GO:0060759 | regulation of response to cytokine stimulus | 22/1235 | 140/10880 | 0.0708857382034578 | 0.999997914989212 | 0.999997914989212 | EXT1/APOA1/ISG15/SMIM30/NLRC5/OAS3/PARP14/PTP | 22 | FALSE | FALSE |
| robust_up | BP | GO:0030317 | flagellated sperm motility | 12/1235 | 67/10880 | 0.0724355183890706 | 0.999997914989212 | 0.999997914989212 | TTLL1/DPCD/BBS2/VDAC3/ZMYND12/CCDC40/KIAA0319 | 12 | FALSE | FALSE |
| robust_up | BP | GO:0097722 | sperm motility | 12/1235 | 67/10880 | 0.0724355183890706 | 0.999997914989212 | 0.999997914989212 | TTLL1/DPCD/BBS2/VDAC3/ZMYND12/CCDC40/KIAA0319 | 12 | FALSE | FALSE |
| robust_up | BP | GO:0002712 | regulation of B cell mediated immunity | 7/1235 | 33/10880 | 0.0732104237226313 | 0.999997914989212 | 0.999997914989212 | PARP3/PTPRC/KMT5C/MSH2/PMS2/PAXIP1/HMCES | 7 | FALSE | FALSE |
| robust_up | BP | GO:0002889 | regulation of immunoglobulin mediated immune respon | 7/1235 | 33/10880 | 0.0732104237226313 | 0.999997914989212 | 0.999997914989212 | PARP3/PTPRC/KMT5C/MSH2/PMS2/PAXIP1/HMCES | 7 | FALSE | FALSE |
| robust_up | BP | GO:0008053 | mitochondrial fusion | 7/1235 | 33/10880 | 0.0732104237226313 | 0.999997914989212 | 0.999997914989212 | BAX/USP30/GDAP1/FUNDC1/BAK1/OMA1/PARL | 7 | FALSE | FALSE |
| robust_up | BP | GO:0032088 | negative regulation of NF-kappaB transcription factor ac | 7/1235 | 33/10880 | 0.0732104237226313 | 0.999997914989212 | 0.999997914989212 | MTURN/PRMT2/NLRC5/CDK5RAP3/COMMD6/PARP10/L | 7 | FALSE | FALSE |
| robust_up | BP | GO:0035082 | axoneme assembly | 7/1235 | 33/10880 | 0.0732104237226313 | 0.999997914989212 | 0.999997914989212 | TTLL1/BBS2/ZMYND12/CCDC40/SPACA9/BBOF1/STK36 | 7 | FALSE | FALSE |
| robust_up | BP | GO:0000077 | DNA damage checkpoint signaling | 16/1235 | 96/10880 | 0.07372736627671 | 0.999997914989212 | 0.999997914989212 | CCND1/BRSK1/FBXO4/RPS27L/TIPRL/PARP9/RHNO1/XP | 16 | FALSE | FALSE |
| robust_up | BP | GO:0044092 | negative regulation of molecular function | 35/1235 | 241/10880 | 0.0746407375393792 | 0.999997914989212 | 0.999997914989212 | BAX/NPPA/MTURN/THY1/PEX19/NR0B2/TNNI3/PRMT2/ | 35 | TRUE | FALSE |
| robust_up | BP | GO:0006164 | purine nucleotide biosynthetic process | 22/1235 | 141/10880 | 0.0754048338334351 | 0.999997914989212 | 0.999997914989212 | NPPA/HPRT1/NDUFB8/NDUFV3/NMNAT1/NDUFB5/GUK | 22 | TRUE | FALSE |
| robust_up | BP | GO:0140888 | interferon-mediated signaling pathway | 14/1235 | 82/10880 | 0.0769625591586017 | 0.999997914989212 | 0.999997914989212 | ISG15/SMIM30/NLRC5/OAS3/PARP14/OAS1/OAS2/PARP | 14 | FALSE | FALSE |
| robust_up | BP | GO:0007007 | inner mitochondrial membrane organization | 8/1235 | 40/10880 | 0.0770311213551237 | 0.999997914989212 | 0.999997914989212 | APOO/GHITM/COX18/TIMM29/MTX2/CHCHD10/CHCHD | 8 | FALSE | FALSE |
| robust_up | BP | GO:1905168 | positive regulation of double-strand break repair via h | 8/1235 | 40/10880 | 0.0770311213551237 | 0.999997914989212 | 0.999997914989212 | MEAF6/WDR48/RUVBL1/PRMT1/MBTD1/DMAP1/SKP2/ | 8 | FALSE | FALSE |
| robust_up | BP | GO:0000038 | very long-chain fatty acid metabolic process | 6/1235 | 27/10880 | 0.0779038480627952 | 0.999997914989212 | 0.999997914989212 | ACOT1/ACSL6/ACAA1/TECRL/HACD4/ACOX2 | 6 | FALSE | FALSE |
| robust_up | BP | GO:0048713 | regulation of oligodendrocyte differentiation | 6/1235 | 27/10880 | 0.0779038480627952 | 0.999997914989212 | 0.999997914989212 | IL34/TENM4/CLCN2/MDK/PTN/DUSP15 | 6 | FALSE | FALSE |
| robust_up | BP | GO:0071901 | negative regulation of protein serine/threonine kinase a | 6/1235 | 27/10880 | 0.0779038480627952 | 0.999997914989212 | 0.999997914989212 | NPPA/PKIA/GADD45A/CDK5RAP3/MEN1/STK38 | 6 | TRUE | FALSE |
| robust_up | BP | GO:0016445 | somatic diversification of immunoglobulins | 9/1235 | 47/10880 | 0.0790787230017822 | 0.999997914989212 | 0.999997914989212 | UNG/PARP3/PTPRC/KMT5C/MSH2/PMS2/PAXIP1/HMCE | 9 | FALSE | FALSE |
| robust_up | BP | GO:0002200 | somatic diversification of immune receptors | 10/1235 | 54/10880 | 0.0799169940429054 | 0.999997914989212 | 0.999997914989212 | UNG/PARP3/PTPRC/KMT5C/MSH2/PMS2/HMGB2/PAXIP | 10 | FALSE | FALSE |
| robust_up | BP | GO:0045123 | cellular extravasation | 10/1235 | 54/10880 | 0.0799169940429054 | 0.999997914989212 | 0.999997914989212 | JAM3/SELL/PODXL2/JAML/EXT1/THY1/SPN/ADAM8/ITG | 10 | FALSE | FALSE |
| robust_up | BP | GO:0002700 | regulation of production of molecular mediator of imm | 18/1235 | 112/10880 | 0.0805239278155853 | 0.999997914989212 | 0.999997914989212 | NLRX1/APOA1/TNFRSF4/PARP3/PTPRC/B2M/CUEDC2/K[illegible] | 18 | FALSE | FALSE |
| robust_up | BP | GO:0000729 | DNA double-strand break processing | 5/1235 | 21/10880 | 0.0812877990140705 | 0.999997914989212 | 0.999997914989212 | HELB/RAD52/SETMAR/SKP2/SLX4 | 5 | FALSE | FALSE |
| robust_up | BP | GO:1904706 | negative regulation of vascular associated smooth muscl | 5/1235 | 21/10880 | 0.0812877990140705 | 0.999997914989212 | 0.999997914989212 | MYOCD/APLN/RBM10/EFEMP2/MEF2C | 5 | FALSE | FALSE |
| robust_up | BP | GO:0008210 | estrogen metabolic process | 4/1235 | 15/10880 | 0.0813379025459902 | 0.999997914989212 | 0.999997914989212 | HSD17B12/CHST10/HSD17B8/DHRS11 | 4 | FALSE | FALSE |
| robust_up | BP | GO:0019365 | pyridine nucleotide salvage | 4/1235 | 15/10880 | 0.0813379025459902 | 0.999997914989212 | 0.999997914989212 | NMNAT1/PARP9/PARP10/NAXD | 4 | FALSE | FALSE |
| robust_up | BP | GO:0034355 | NAD+ biosynthetic process via the salvage pathway | 4/1235 | 15/10880 | 0.0813379025459902 | 0.999997914989212 | 0.999997914989212 | NMNAT1/PARP9/PARP10/NAXD | 4 | FALSE | FALSE |
| robust_up | BP | GO:0035089 | establishment of apical/basal cell polarity | 4/1235 | 15/10880 | 0.0813379025459902 | 0.999997914989212 | 0.999997914989212 | TTC8/FSCN1/IFT20/PATJ | 4 | FALSE | FALSE |
| robust_up | BP | GO:0045655 | regulation of monocyte differentiation | 4/1235 | 15/10880 | 0.0813379025459902 | 0.999997914989212 | 0.999997914989212 | IL34/INPP5D/IRF7/CD74 | 4 | FALSE | FALSE |
| robust_up | BP | GO:0032728 | positive regulation of interferon-beta production | 7/1235 | 34/10880 | 0.0835860948108468 | 0.999997914989212 | 0.999997914989212 | ISG15/OAS3/OAS1/OAS2/IRF7/IFIH1/HMGB2 | 7 | FALSE | FALSE |
| robust_up | BP | GO:0050795 | regulation of behavior | 7/1235 | 34/10880 | 0.0835860948108468 | 0.999997914989212 | 0.999997914989212 | ARRDC3/NAPEPLD/MDK/PENK/PTGDS/CFAP20/MEF2C | 7 | FALSE | FALSE |
| robust_up | BP | GO:0051154 | negative regulation of striated muscle cell differentiatio | 7/1235 | 34/10880 | 0.0835860948108468 | 0.999997914989212 | 0.999997914989212 | MYOCD/RGS2/RGS4/PAK1/HDAC3/FZD7/BHLHE41 | 7 | FALSE | FALSE |

| set | ONTOLOGY | ID | Description | GeneRatio | BgRatio | pvalue | p.adjust | qvalue | geneID | Count | contains_NPPA | contains_NPPB |
|---|---|---|---|---|---|---|---|---|---|---|---|---|
| robust_up | BP | GO:0089718 | amino acid import across plasma membrane | 7/1235 | 34/10880 | 0.0835860948108468 | 0.999997914989212 | 0.999997914989212 | RGS2/GRM1/GFAP/SLC6A13/RGS4/SLC43A2/SLC22A4 | 7 | FALSE | FALSE |
| robust_up | BP | GO:0019674 | NAD+ metabolic process | 8/1235 | 41/10880 | 0.0866507442531374 | 0.999997914989212 | 0.999997914989212 | NMNAT1/SLC25A11/PARP9/NADK2/QPRT/SARM1/PARP | 8 | FALSE | FALSE |
| robust_up | BP | GO:0098586 | cellular response to virus | 8/1235 | 41/10880 | 0.0866507442531374 | 0.999997914989212 | 0.999997914989212 | BAX/EXT1/IFI44/OAS1/IFI6/PENK/IFIH1/IFNGR2 | 8 | FALSE | FALSE |
| robust_up | BP | GO:0070585 | protein localization to mitochondrion | 11/1235 | 62/10880 | 0.0876855823211173 | 0.999997914989212 | 0.999997914989212 | BAX/ISG15/PAM16/COX18/TIMM29/MTX2/GRPEL2/O | 11 | FALSE | FALSE |
| robust_up | BP | GO:0045744 | negative regulation of G protein-coupled receptor signa | 9/1235 | 48/10880 | 0.0880150180356352 | 0.999997914989212 | 0.999997914989212 | RGS2/ARRDC3/BICD1/APLP1/APLN/RGS4/STMN1/UBQL | 9 | FALSE | FALSE |
| robust_up | BP | GO:0006505 | GPI anchor metabolic process | 6/1235 | 28/10880 | 0.0900793291082128 | 0.999997914989212 | 0.999997914989212 | DPM1/PGAP3/PIGB/PIGV/PIGF/PIGP | 6 | FALSE | FALSE |
| robust_up | BP | GO:0006506 | GPI anchor biosynthetic process | 6/1235 | 28/10880 | 0.0900793291082128 | 0.999997914989212 | 0.999997914989212 | DPM1/PGAP3/PIGB/PIGV/PIGF/PIGP | 6 | FALSE | FALSE |
| robust_up | BP | GO:0043101 | purine-containing compound salvage | 6/1235 | 28/10880 | 0.0900793291082128 | 0.999997914989212 | 0.999997914989212 | HPRT1/NMNAT1/PARP9/MTAP/PARP10/NAXD | 6 | FALSE | FALSE |
| robust_up | BP | GO:0045738 | negative regulation of DNA repair | 6/1235 | 28/10880 | 0.0900793291082128 | 0.999997914989212 | 0.999997914989212 | HELB/MAGEF1/RECQL5/C1QBP/PRMT1/NUDT16L1 | 6 | FALSE | FALSE |
| robust_up | BP | GO:0051204 | protein insertion into mitochondrial membrane | 6/1235 | 28/10880 | 0.0900793291082128 | 0.999997914989212 | 0.999997914989212 | BAX/COX18/TIMM29/MTX2/TOMM7/MOAP1 | 6 | FALSE | FALSE |
| robust_up | BP | GO:0061744 | motor behavior | 6/1235 | 28/10880 | 0.0900793291082128 | 0.999997914989212 | 0.999997914989212 | EXT1/B4GALNT1/BORCS7/MFSD8/SGSH/NR3C1 | 6 | FALSE | FALSE |
| robust_up | BP | GO:0180046 | GPI anchored protein biosynthesis | 6/1235 | 28/10880 | 0.0900793291082128 | 0.999997914989212 | 0.999997914989212 | DPM1/PGAP3/PIGB/PIGV/PIGF/PIGP | 6 | FALSE | FALSE |
| robust_up | BP | GO:2000781 | positive regulation of double-strand break repair | 14/1235 | 84/10880 | 0.0901362501530278 | 0.999997914989212 | 0.999997914989212 | MEAF6/PARP3/PNKP/WDR48/RUVBL1/SETMAR/KMT5C/ | 14 | FALSE | FALSE |
| robust_up | BP | GO:0060294 | cilium movement involved in cell motility | 12/1235 | 70/10880 | 0.0942680249909061 | 0.999997914989212 | 0.999997914989212 | TTLL1/DPCD/BBS2/VDAC3/ZMYND12/CCDC40/KIAA0319 | 12 | FALSE | FALSE |
| robust_up | BP | GO:0010659 | cardiac muscle cell apoptotic process | 7/1235 | 35/10880 | 0.094758643459129 | 0.999997914989212 | 0.999997914989212 | MYOCD/MDK/SIRT4/CAMK2A/NOL3/HAND2/SIRT5 | 7 | FALSE | FALSE |
| robust_up | BP | GO:0010662 | regulation of striated muscle cell apoptotic process | 7/1235 | 35/10880 | 0.094758643459129 | 0.999997914989212 | 0.999997914989212 | MYOCD/MDK/SIRT4/CAMK2A/NOL3/HAND2/SIRT5 | 7 | FALSE | FALSE |
| robust_up | BP | GO:0006625 | protein targeting to peroxisome | 3/1235 | 10/10880 | 0.0952400204595491 | 0.999997914989212 | 0.999997914989212 | PEX19/PEX1/PEX12 | 3 | FALSE | FALSE |
| robust_up | BP | GO:0016185 | synaptic vesicle budding from presynaptic endocytic z | 3/1235 | 10/10880 | 0.0952400204595491 | 0.999997914989212 | 0.999997914989212 | AP3M2/MX2/MX1 | 3 | FALSE | FALSE |
| robust_up | BP | GO:0019673 | GDP-mannose metabolic process | 3/1235 | 10/10880 | 0.0952400204595491 | 0.999997914989212 | 0.999997914989212 | DPM1/MPI/GUK1 | 3 | FALSE | FALSE |
| robust_up | BP | GO:0032098 | regulation of appetite | 3/1235 | 10/10880 | 0.0952400204595491 | 0.999997914989212 | 0.999997914989212 | BBS2/POMC/NENF | 3 | FALSE | FALSE |
| robust_up | BP | GO:0035721 | intraciliary retrograde transport | 3/1235 | 10/10880 | 0.0952400204595491 | 0.999997914989212 | 0.999997914989212 | DYNLL1/DYNC2LI1/IFT43 | 3 | FALSE | FALSE |
| robust_up | BP | GO:0042541 | hemoglobin biosynthetic process | 3/1235 | 10/10880 | 0.0952400204595491 | 0.999997914989212 | 0.999997914989212 | FECH/PRMT1/INHBA | 3 | FALSE | FALSE |
| robust_up | BP | GO:0043586 | tongue development | 3/1235 | 10/10880 | 0.0952400204595491 | 0.999997914989212 | 0.999997914989212 | HAND2/CYP26B1/KIT | 3 | FALSE | FALSE |
| robust_up | BP | GO:0050665 | hydrogen peroxide biosynthetic process | 3/1235 | 10/10880 | 0.0952400204595491 | 0.999997914989212 | 0.999997914989212 | SOD1/ZNF205/MPV17L | 3 | FALSE | FALSE |
| robust_up | BP | GO:0051873 | killing by host of symbiont cells | 3/1235 | 10/10880 | 0.0952400204595491 | 0.999997914989212 | 0.999997914989212 | GSDMB/GAPDH/POMC | 3 | FALSE | FALSE |
| robust_up | BP | GO:0060330 | regulation of response to type II interferon | 3/1235 | 10/10880 | 0.0952400204595491 | 0.999997914989212 | 0.999997914989212 | NLRC5/PARP14/PARP9 | 3 | FALSE | FALSE |
| robust_up | BP | GO:0060334 | regulation of type II interferon-mediated signaling path | 3/1235 | 10/10880 | 0.0952400204595491 | 0.999997914989212 | 0.999997914989212 | NLRC5/PARP14/PARP9 | 3 | FALSE | FALSE |
| robust_up | BP | GO:0170044 | non-proteinogenic amino acid catabolic process | 3/1235 | 10/10880 | 0.0952400204595491 | 0.999997914989212 | 0.999997914989212 | DDO/ALDH4A1/ALDH5A1 | 3 | FALSE | FALSE |
| robust_up | BP | GO:2000095 | regulation of Wnt signaling pathway, planar cell polarit | 3/1235 | 10/10880 | 0.0952400204595491 | 0.999997914989212 | 0.999997914989212 | DACT1/MKS1/NPHP3 | 3 | FALSE | FALSE |
| robust_up | BP | GO:0007026 | negative regulation of microtubule depolymerization | 5/1235 | 22/10880 | 0.095818277451242 | 0.999997914989212 | 0.999997914989212 | MID1/CIB1/ARHGEF2/BBOF1/SPECC1L | 5 | FALSE | FALSE |
| robust_up | BP | GO:0009219 | pyrimidine deoxyribonucleotide metabolic process | 5/1235 | 22/10880 | 0.095818277451242 | 0.999997914989212 | 0.999997914989212 | UNG/CMPK2/TYMP/NT5M/DCTPP1 | 5 | FALSE | FALSE |
| robust_up | BP | GO:1901659 | glycosyl compound biosynthetic process | 5/1235 | 22/10880 | 0.095818277451242 | 0.999997914989212 | 0.999997914989212 | HPRT1/DNPH1/ADA2/NT5E/MTAP | 5 | FALSE | FALSE |
| robust_up | BP | GO:1990166 | protein localization to site of double-strand break | 5/1235 | 22/10880 | 0.095818277451242 | 0.999997914989212 | 0.999997914989212 | PARP3/RPA1/IFFO1/RHNO1/SKP2 | 5 | FALSE | FALSE |
| robust_up | BP | GO:0043525 | positive regulation of neuron apoptotic process | 9/1235 | 49/10880 | 0.0975248463327395 | 0.999997914989212 | 0.999997914989212 | BAX/NOS1/HDAC3/EPHA7/CASP8/NR3C1/BBC3/CASP9/[illegible] | 9 | FALSE | FALSE |
| robust_up | BP | GO:0048872 | homeostasis of number of cells | 37/1235 | 263/10880 | 0.0979481898922645 | 0.999997914989212 | 0.999997914989212 | TSPAN9/JAM3/BAX/EXT1/FECH/TMEM14C/ISG15/OCIA | 37 | FALSE | FALSE |
| robust_up | BP | GO:0140053 | mitochondrial gene expression | 24/1235 | 161/10880 | 0.0985752972680304 | 0.999997914989212 | 0.999997914989212 | MRPS21/GFM2/MRPL46/MRPL10/GTPBP3/MRPS14/UQ[illegible] | 24 | FALSE | FALSE |
| robust_up | BP | GO:0002693 | positive regulation of cellular extravasation | 4/1235 | 16/10880 | 0.0991186911808383 | 0.999997914989212 | 0.999997914989212 | JAM3/THY1/ADAM8/MDK | 4 | FALSE | FALSE |
| robust_up | BP | GO:0006525 | arginine metabolic process | 4/1235 | 16/10880 | 0.0991186911808383 | 0.999997914989212 | 0.999997914989212 | ODC1/NOS1/FAH/AZIN2 | 4 | FALSE | FALSE |
| robust_up | BP | GO:0006536 | glutamate metabolic process | 4/1235 | 16/10880 | 0.0991186911808383 | 0.999997914989212 | 0.999997914989212 | ALDH4A1/ALDH18A1/ADHFE1/ALDH5A1 | 4 | FALSE | FALSE |
| robust_up | BP | GO:0009223 | pyrimidine deoxyribonucleotide catabolic process | 4/1235 | 16/10880 | 0.0991186911808383 | 0.999997914989212 | 0.999997914989212 | UNG/TYMP/NT5M/DCTPP1 | 4 | FALSE | FALSE |
| robust_up | BP | GO:0010623 | programmed cell death involved in cell development | 4/1235 | 16/10880 | 0.0991186911808383 | 0.999997914989212 | 0.999997914989212 | BAX/SOD1/MAEL/KIT | 4 | FALSE | FALSE |
| robust_up | BP | GO:0016082 | synaptic vesicle priming | 4/1235 | 16/10880 | 0.0991186911808383 | 0.999997914989212 | 0.999997914989212 | BRSK1/EFR3A/SNCA/NAPB | 4 | FALSE | FALSE |
| robust_up | BP | GO:0035795 | negative regulation of mitochondrial membrane permea | 4/1235 | 16/10880 | 0.0991186911808383 | 0.999997914989212 | 0.999997914989212 | IER3/NOL3/MPV17L/BAK1 | 4 | FALSE | FALSE |
| robust_up | BP | GO:0061577 | calcium ion transmembrane transport via high voltage-g | 4/1235 | 16/10880 | 0.0991186911808383 | 0.999997914989212 | 0.999997914989212 | NPPA/NOS1/BIN1/CACNB3 | 4 | TRUE | FALSE |
| robust_up | BP | GO:0062099 | negative regulation of programmed necrotic cell death | 4/1235 | 16/10880 | 0.0991186911808383 | 0.999997914989212 | 0.999997914989212 | NOL3/CASP8/ARHGEF2/MUTYH | 4 | FALSE | FALSE |
| robust_up | BP | GO:2001014 | regulation of skeletal muscle cell differentiation | 4/1235 | 16/10880 | 0.0991186911808383 | 0.999997914989212 | 0.999997914989212 | MYOCD/UQCC2/MEF2C/CYP26B1 | 4 | FALSE | FALSE |
| robust_up | BP | GO:0002832 | negative regulation of response to biotic stimulus | 17/1235 | 108/10880 | 0.101530906997743 | 0.999997914989212 | 0.999997914989212 | NLRX1/PCBP2/ISG15/INPP5D/SMIM30/NLRC5/OAS3/PA | 17 | FALSE | FALSE |
| robust_up | BP | GO:0006282 | regulation of DNA repair | 28/1235 | 193/10880 | 0.102856056357454 | 0.999997914989212 | 0.999997914989212 | CBX8/HELB/MEAF6/PARP3/RAD52/MAGEF1/PNKP/REC[illegible] | 28 | FALSE | FALSE |
| robust_up | BP | GO:0035601 | protein deacylation | 6/1235 | 29/10880 | 0.103223010556639 | 0.999997914989212 | 0.999997914989212 | BEX4/SIRT7/HDAC3/SIRT4/SIRT5/ABHD10 | 6 | FALSE | FALSE |
| robust_up | BP | GO:0120316 | sperm flagellum assembly | 6/1235 | 29/10880 | 0.103223010556639 | 0.999997914989212 | 0.999997914989212 | TTLL1/BBS2/VDAC3/ZMYND12/BBOF1/CCDC159 | 6 | FALSE | FALSE |
| robust_up | BP | GO:0060337 | type I interferon-mediated signaling pathway | 11/1235 | 64/10880 | 0.104568668020716 | 0.999997914989212 | 0.999997914989212 | ISG15/SMIM30/NLRC5/OAS3/OAS1/OAS2/STAT2/IRF7/R | 11 | FALSE | FALSE |
| robust_up | BP | GO:0097479 | synaptic vesicle localization | 10/1235 | 57/10880 | 0.106390918721826 | 0.999997914989212 | 0.999997914989212 | BRSK1/LIN7B/AP3M2/BLOC1S5/MX2/BLOC1S4/MX1/BS | 10 | FALSE | FALSE |
| robust_up | BP | GO:1902017 | regulation of cilium assembly | 10/1235 | 57/10880 | 0.106390918721826 | 0.999997914989212 | 0.999997914989212 | LIMK2/DYNC2LI1/KIF24/KCTD17/ODF2L/WRAP73/IFT20 | 10 | FALSE | FALSE |
| robust_up | BP | GO:0010656 | negative regulation of muscle cell apoptotic process | 7/1235 | 36/10880 | 0.106715922396725 | 0.999997914989212 | 0.999997914989212 | MYOCD/ESR1/MDK/SIRT4/NOL3/HAND2/SIRT5 | 7 | FALSE | FALSE |
| robust_up | BP | GO:0098732 | macromolecule deacylation | 7/1235 | 36/10880 | 0.106715922396725 | 0.999997914989212 | 0.999997914989212 | BEX4/LYPLAL1/SIRT7/HDAC3/SIRT4/SIRT5/ABHD10 | 7 | FALSE | FALSE |
| robust_up | BP | GO:0032543 | mitochondrial translation | 19/1235 | 124/10880 | 0.106852953471231 | 0.999997914989212 | 0.999997914989212 | MRPS21/GFM2/MRPL46/MRPL10/MRPS14/UQCC2/COA | 19 | FALSE | FALSE |
| robust_up | BP | GO:2001222 | regulation of neuron migration | 8/1235 | 43/10880 | 0.10788454152987 | 0.999997914989212 | 0.999997914989212 | VRK1/CAMK2B/ULK4/GPR173/MDK/CAMK2A/GNRH1/A | 8 | FALSE | FALSE |
| robust_up | BP | GO:0046328 | regulation of JNK cascade | 17/1235 | 109/10880 | 0.108243920577027 | 0.999997914989212 | 0.999997914989212 | MDFIC/RGS2/NPPA/MTURN/NRK/EDA2R/DACT1/ULK4/ | 17 | TRUE | FALSE |
| robust_up | BP | GO:0001539 | cilium or flagellum-dependent cell motility | 12/1235 | 72/10880 | 0.110824683624453 | 0.999997914989212 | 0.999997914989212 | TTLL1/DPCD/BBS2/VDAC3/ZMYND12/CCDC40/KIAA0319 | 12 | FALSE | FALSE |
| robust_up | BP | GO:0060285 | cilium-dependent cell motility | 12/1235 | 72/10880 | 0.110824683624453 | 0.999997914989212 | 0.999997914989212 | TTLL1/DPCD/BBS2/VDAC3/ZMYND12/CCDC40/KIAA0319 | 12 | FALSE | FALSE |
| robust_up | BP | GO:0002495 | antigen processing and presentation of peptide antigen [illegible] | 5/1235 | 23/10880 | 0.111565948500995 | 0.999997914989212 | 0.999997914989212 | B2M/HLA-DMB/LGMN/CD74/HLA-DOA | 5 | FALSE | FALSE |
| robust_up | BP | GO:0006476 | protein deacetylation | 5/1235 | 23/10880 | 0.111565948500995 | 0.999997914989212 | 0.999997914989212 | BEX4/SIRT7/HDAC3/SIRT4/SIRT5 | 5 | FALSE | FALSE |

| set | ONTOLOGY | ID | Description | GeneRatio | BgRatio | pvalue | p.adjust | qvalue | geneID | Count | contains_NPPA | contains_NPPB |
|---|---|---|---|---|---|---|---|---|---|---|---|---|
| robust_up | BP | GO:0006656 | phosphatidylcholine biosynthetic process | 5/1235 | 23/10880 | 0.111565948500995 | 0.999997914989212 | 0.999997914989212 | APOA1/SLC44A3/SLC44A2/CHKA/CEPT1 | 5 | FALSE | FALSE |
| robust_up | BP | GO:0008535 | respiratory chain complex IV assembly | 5/1235 | 23/10880 | 0.111565948500995 | 0.999997914989212 | 0.999997914989212 | COX18/COA3/COA5/SMIM20/MT-CO3 | 5 | FALSE | FALSE |
| robust_up | BP | GO:0019886 | antigen processing and presentation of exogenous pepti | 5/1235 | 23/10880 | 0.111565948500995 | 0.999997914989212 | 0.999997914989212 | B2M/HLA-DMB/LGMN/CD74/HLA-DOA | 5 | FALSE | FALSE |
| robust_up | BP | GO:0031342 | negative regulation of cell killing | 5/1235 | 23/10880 | 0.111565948500995 | 0.999997914989212 | 0.999997914989212 | INPP5D/PTPRC/CLU/HLA-B/KLRD1 | 5 | FALSE | FALSE |
| robust_up | BP | GO:0060914 | heart formation | 5/1235 | 23/10880 | 0.111565948500995 | 0.999997914989212 | 0.999997914989212 | EXT1/MKS1/HAND2/MEF2C/TBX5 | 5 | FALSE | FALSE |
| robust_up | BP | GO:1905207 | regulation of cardiocyte differentiation | 5/1235 | 23/10880 | 0.111565948500995 | 0.999997914989212 | 0.999997914989212 | MYOCD/HDAC3/FZD7/MEF2C/TBX5 | 5 | FALSE | FALSE |
| robust_up | BP | GO:0002377 | immunoglobulin production | 11/1235 | 65/10880 | 0.113675254168594 | 0.999997914989212 | 0.999997914989212 | UNG/TNFRSF4/PARP3/PTPRC/KMT5C/MSH2/PMS2/TRA | 11 | FALSE | FALSE |
| robust_up | BP | GO:0030330 | DNA damage response, signal transduction by p53 class | 11/1235 | 65/10880 | 0.113675254168594 | 0.999997914989212 | 0.999997914989212 | RPS27L/CRADD/SESN2/PSMD10/RBX1/PLK2/MDM4/NDU | 11 | FALSE | FALSE |
| robust_up | BP | GO:0051054 | positive regulation of DNA metabolic process | 32/1235 | 227/10880 | 0.114637311275463 | 0.999997914989212 | 0.999997914989212 | BAX/CBX8/MEAF6/PARP3/FBXO4/RFC4/PNKP/PTPRC/ | 32 | FALSE | FALSE |
| robust_up | BP | GO:0055007 | cardiac muscle cell differentiation | 17/1235 | 110/10880 | 0.115222143304518 | 0.999997914989212 | 0.999997914989212 | MYOCD/RGS2/NPPA/FHOD3/MYL2/ACADM/RGS4/PAK1/ | 17 | TRUE | FALSE |
| robust_up | BP | GO:0042743 | hydrogen peroxide metabolic process | 6/1235 | 30/10880 | 0.117306146458116 | 0.999997914989212 | 0.999997914989212 | PXDNL/SOD1/PRDX3/ZNF205/MPV17L/SNCA | 6 | FALSE | FALSE |
| robust_up | BP | GO:0061844 | antimicrobial humoral immune response mediated by an | 6/1235 | 30/10880 | 0.117306146458116 | 0.999997914989212 | 0.999997914989212 | CXCL9/HMGN2/GAPDH/B2M/POMC/TOR2A | 6 | FALSE | FALSE |
| robust_up | BP | GO:0090151 | establishment of protein localization to mitochondrial | 6/1235 | 30/10880 | 0.117306146458116 | 0.999997914989212 | 0.999997914989212 | BAX/COX18/TIMM29/MTX2/TOMM7/MOAP1 | 6 | FALSE | FALSE |
| robust_up | BP | GO:0001975 | response to amphetamine | 4/1235 | 17/10880 | 0.118523056981166 | 0.999997914989212 | 0.999997914989212 | RGS2/HPRT1/RGS4/SOD1 | 4 | FALSE | FALSE |
| robust_up | BP | GO:0006098 | pentose-phosphate shunt | 4/1235 | 17/10880 | 0.118523056981166 | 0.999997914989212 | 0.999997914989212 | RBKS/PGLS/RPIA/RPE | 4 | FALSE | FALSE |
| robust_up | BP | GO:0046128 | purine ribonucleoside metabolic process | 4/1235 | 17/10880 | 0.118523056981166 | 0.999997914989212 | 0.999997914989212 | HPRT1/ADA2/NT5E/MTAP | 4 | FALSE | FALSE |
| robust_up | BP | GO:0048261 | negative regulation of receptor-mediated endocytosis | 4/1235 | 17/10880 | 0.118523056981166 | 0.999997914989212 | 0.999997914989212 | UNC119/B2M/ANKRD13D/UBQLN2 | 4 | FALSE | FALSE |
| robust_up | BP | GO:0055022 | negative regulation of cardiac muscle tissue growth | 4/1235 | 17/10880 | 0.118523056981166 | 0.999997914989212 | 0.999997914989212 | RGS2/RGS4/PAK1/TBX5 | 4 | FALSE | FALSE |
| robust_up | BP | GO:0061050 | regulation of cell growth involved in cardiac muscle cel | 4/1235 | 17/10880 | 0.118523056981166 | 0.999997914989212 | 0.999997914989212 | RGS2/RGS4/PAK1/COL14A1 | 4 | FALSE | FALSE |
| robust_up | BP | GO:0061117 | negative regulation of heart growth | 4/1235 | 17/10880 | 0.118523056981166 | 0.999997914989212 | 0.999997914989212 | RGS2/RGS4/PAK1/TBX5 | 4 | FALSE | FALSE |
| robust_up | BP | GO:0061162 | establishment of monopolar cell polarity | 4/1235 | 17/10880 | 0.118523056981166 | 0.999997914989212 | 0.999997914989212 | TTC8/FSCN1/IFT20/PATJ | 4 | FALSE | FALSE |
| robust_up | BP | GO:0061339 | establishment or maintenance of monopolar cell polarit | 4/1235 | 17/10880 | 0.118523056981166 | 0.999997914989212 | 0.999997914989212 | TTC8/FSCN1/IFT20/PATJ | 4 | FALSE | FALSE |
| robust_up | BP | GO:0070242 | thymocyte apoptotic process | 4/1235 | 17/10880 | 0.118523056981166 | 0.999997914989212 | 0.999997914989212 | BAX/ADAM8/BAK1/BBC3 | 4 | FALSE | FALSE |
| robust_up | BP | GO:0072662 | protein localization to peroxisome | 4/1235 | 17/10880 | 0.118523056981166 | 0.999997914989212 | 0.999997914989212 | PEX19/PEX1/PEX3/PEX12 | 4 | FALSE | FALSE |
| robust_up | BP | GO:0008202 | steroid metabolic process | 29/1235 | 204/10880 | 0.118713656711318 | 0.999997914989212 | 0.999997914989212 | HSD17B12/APOA1/FECH/NR0B2/CHST10/CLCN2/ESR1/H | 29 | FALSE | FALSE |
| robust_up | BP | GO:0006940 | regulation of smooth muscle contraction | 7/1235 | 37/10880 | 0.119439772739468 | 0.999997914989212 | 0.999997914989212 | MYOCD/RGS2/TNNI3/SOD1/CHRM2/KIT/ITGA2 | 7 | FALSE | FALSE |
| robust_up | BP | GO:0007099 | centriole replication | 7/1235 | 37/10880 | 0.119439772739468 | 0.999997914989212 | 0.999997914989212 | KIAA0753/CETN2/RTTN/CEP192/PLK2/PPP1R35/CNTROB | 7 | FALSE | FALSE |
| robust_up | BP | GO:0008089 | anterograde axonal transport | 7/1235 | 37/10880 | 0.119439772739468 | 0.999997914989212 | 0.999997914989212 | HSPB1/AP3M2/BLOC1S5/DLG2/KIF1A/SOD1/BLOC1S4 | 7 | FALSE | FALSE |
| robust_up | BP | GO:0009116 | nucleoside metabolic process | 7/1235 | 37/10880 | 0.119439772739468 | 0.999997914989212 | 0.999997914989212 | HPRT1/DNPH1/TYMP/ADA2/NT5E/MTAP/NME5 | 7 | FALSE | FALSE |
| robust_up | BP | GO:0009394 | 2'-deoxyribonucleotide metabolic process | 7/1235 | 37/10880 | 0.119439772739468 | 0.999997914989212 | 0.999997914989212 | UNG/DNPH1/CMPK2/TYMP/NT5M/GUK1/DCTPP1 | 7 | FALSE | FALSE |
| robust_up | BP | GO:0000338 | protein deneddylation | 3/1235 | 11/10880 | 0.120335340253107 | 0.999997914989212 | 0.999997914989212 | COPS7B/COPS4/SENP8 | 3 | FALSE | FALSE |
| robust_up | BP | GO:0002399 | MHC class II protein complex assembly | 3/1235 | 11/10880 | 0.120335340253107 | 0.999997914989212 | 0.999997914989212 | B2M/HLA-DMB/HLA-DOA | 3 | FALSE | FALSE |
| robust_up | BP | GO:0002503 | peptide antigen assembly with MHC class II protein com | 3/1235 | 11/10880 | 0.120335340253107 | 0.999997914989212 | 0.999997914989212 | B2M/HLA-DMB/HLA-DOA | 3 | FALSE | FALSE |
| robust_up | BP | GO:0003207 | cardiac chamber formation | 3/1235 | 11/10880 | 0.120335340253107 | 0.999997914989212 | 0.999997914989212 | HAND2/MEF2C/TBX5 | 3 | FALSE | FALSE |
| robust_up | BP | GO:0006283 | transcription-coupled nucleotide-excision repair | 3/1235 | 11/10880 | 0.120335340253107 | 0.999997914989212 | 0.999997914989212 | HMGN1/RBX1/POLR2I | 3 | FALSE | FALSE |
| robust_up | BP | GO:0009084 | glutamine family amino acid biosynthetic process | 3/1235 | 11/10880 | 0.120335340253107 | 0.999997914989212 | 0.999997914989212 | PYCR2/ALDH18A1/PYCR3 | 3 | FALSE | FALSE |
| robust_up | BP | GO:0020027 | hemoglobin metabolic process | 3/1235 | 11/10880 | 0.120335340253107 | 0.999997914989212 | 0.999997914989212 | FECH/PRMT1/INHBA | 3 | FALSE | FALSE |
| robust_up | BP | GO:0038063 | collagen-activated tyrosine kinase receptor signaling pa | 3/1235 | 11/10880 | 0.120335340253107 | 0.999997914989212 | 0.999997914989212 | TSPAN9/COL4A5/COL4A6 | 3 | FALSE | FALSE |
| robust_up | BP | GO:0043174 | nucleoside salvage | 3/1235 | 11/10880 | 0.120335340253107 | 0.999997914989212 | 0.999997914989212 | HPRT1/DNPH1/MTAP | 3 | FALSE | FALSE |
| robust_up | BP | GO:0051124 | synaptic assembly at neuromuscular junction | 3/1235 | 11/10880 | 0.120335340253107 | 0.999997914989212 | 0.999997914989212 | COLQ/LIN7B/AGRN | 3 | FALSE | FALSE |
| robust_up | BP | GO:0055091 | phospholipid homeostasis | 3/1235 | 11/10880 | 0.120335340253107 | 0.999997914989212 | 0.999997914989212 | APOA1/GPAM/ITGB6 | 3 | FALSE | FALSE |
| robust_up | BP | GO:0070142 | synaptic vesicle budding | 3/1235 | 11/10880 | 0.120335340253107 | 0.999997914989212 | 0.999997914989212 | AP3M2/MX2/MX1 | 3 | FALSE | FALSE |
| robust_up | BP | GO:0070213 | protein auto-ADP-ribosylation | 3/1235 | 11/10880 | 0.120335340253107 | 0.999997914989212 | 0.999997914989212 | PARP3/PARP10/PARP12 | 3 | FALSE | FALSE |
| robust_up | BP | GO:0071361 | cellular response to ethanol | 3/1235 | 11/10880 | 0.120335340253107 | 0.999997914989212 | 0.999997914989212 | TP53INP1/SLC23A2/ADCY7 | 3 | FALSE | FALSE |
| robust_up | BP | GO:0141201 | pyroptotic cell death | 3/1235 | 11/10880 | 0.120335340253107 | 0.999997914989212 | 0.999997914989212 | GSDMB/CASP1/CARD8 | 3 | FALSE | FALSE |
| robust_up | BP | GO:1905907 | negative regulation of amyloid fibril formation | 3/1235 | 11/10880 | 0.120335340253107 | 0.999997914989212 | 0.999997914989212 | PFDN4/PFDN2/CLU | 3 | FALSE | FALSE |
| robust_up | BP | GO:0002708 | positive regulation of lymphocyte mediated immunity | 11/1235 | 66/10880 | 0.123219544343652 | 0.999997914989212 | 0.999997914989212 | PTPRC/B2M/KMT5C/MSH2/PMS2/RSAD2/TRAF2/HLA-B/ | 11 | FALSE | FALSE |
| robust_up | BP | GO:0002705 | positive regulation of leukocyte mediated immunity | 13/1235 | 81/10880 | 0.124706333610826 | 0.999997914989212 | 0.999997914989212 | PTPRC/B2M/POMC/KMT5C/MSH2/PMS2/RSAD2/TRAF2/ | 13 | FALSE | FALSE |
| robust_up | BP | GO:0009314 | response to radiation | 43/1235 | 318/10880 | 0.126470045708764 | 0.999997914989212 | 0.999997914989212 | BAX/UNC119/EXT1/CCND1/BBS10/SWI5/PLEKHB1/BRS | 43 | FALSE | FALSE |
| robust_up | BP | GO:0051205 | protein insertion into membrane | 10/1235 | 59/10880 | 0.12651975978972 | 0.999997914989212 | 0.999997914989212 | EMC2/BAX/WDR83OS/COX18/TIMM29/MTX2/REEP1/T | 10 | FALSE | FALSE |
| robust_up | BP | GO:0099111 | microtubule-based transport | 24/1235 | 166/10880 | 0.12694269376446 | 0.999997914989212 | 0.999997914989212 | KIF13A/HSPB1/TTLL1/BICD1/DPCD/DYNLL1/AP3M2/BLO | 24 | FALSE | FALSE |
| robust_up | BP | GO:0003298 | physiological muscle hypertrophy | 5/1235 | 24/10880 | 0.128469256439639 | 0.999997914989212 | 0.999997914989212 | RGS2/NPPA/RGS4/PAK1/COL14A1 | 5 | TRUE | FALSE |
| robust_up | BP | GO:0003301 | physiological cardiac muscle hypertrophy | 5/1235 | 24/10880 | 0.128469256439639 | 0.999997914989212 | 0.999997914989212 | RGS2/NPPA/RGS4/PAK1/COL14A1 | 5 | TRUE | FALSE |
| robust_up | BP | GO:0032261 | purine nucleotide salvage | 5/1235 | 24/10880 | 0.128469256439639 | 0.999997914989212 | 0.999997914989212 | HPRT1/NMNAT1/PARP9/PARP10/NAXD | 5 | FALSE | FALSE |
| robust_up | BP | GO:0061049 | cell growth involved in cardiac muscle cell development | 5/1235 | 24/10880 | 0.128469256439639 | 0.999997914989212 | 0.999997914989212 | RGS2/NPPA/RGS4/PAK1/COL14A1 | 5 | TRUE | FALSE |
| robust_up | BP | GO:0002440 | production of molecular mediator of immune response | 20/1235 | 135/10880 | 0.128649183778762 | 0.999997914989212 | 0.999997914989212 | NLRX1/APOA1/UNG/TNFRSF4/PARP3/PTPRC/B2M/CUED | 20 | FALSE | FALSE |
| robust_up | BP | GO:1902476 | chloride transmembrane transport | 9/1235 | 52/10880 | 0.129435409124243 | 0.999997914989212 | 0.999997914989212 | SLC25A27/CLCN2/GABRE/MFSD8/SLC12A9/FXYD1/SLC2 | 9 | FALSE | FALSE |
| robust_up | BP | GO:0042325 | regulation of phosphorylation | 44/1235 | 327/10880 | 0.130315155014074 | 0.999997914989212 | 0.999997914989212 | HSPB1/UNC119/NPPA/ZNF268/THY1/IL34/CTF1/DYNLL | 44 | TRUE | FALSE |
| robust_up | BP | GO:0060113 | inner ear receptor cell differentiation | 8/1235 | 45/10880 | 0.131706726199197 | 0.999997914989212 | 0.999997914989212 | TTC8/MKS1/SOD1/FZD2/SLITRK6/IFT20/ELMOD3/CTHRC | 8 | FALSE | FALSE |
| robust_up | BP | GO:0045739 | positive regulation of DNA repair | 18/1235 | 120/10880 | 0.132198997865825 | 0.999997914989212 | 0.999997914989212 | CBX8/MEAF6/PARP3/PNKP/WDR48/RUVBL1/SETMAR/K | 18 | FALSE | FALSE |
| robust_up | BP | GO:0070269 | pyroptotic inflammatory response | 6/1235 | 31/10880 | 0.132291641445187 | 0.999997914989212 | 0.999997914989212 | GSDMB/GBP1/CASP1/CASP8/CARD8/CASP6 | 6 | FALSE | FALSE |
| robust_up | BP | GO:0009262 | deoxyribonucleotide metabolic process | 7/1235 | 38/10880 | 0.132906386784154 | 0.999997914989212 | 0.999997914989212 | UNG/DNPH1/CMPK2/TYMP/NT5M/GUK1/DCTPP1 | 7 | FALSE | FALSE |

| set | ONTOLOGY | ID | Description | GeneRatio | BgRatio | pvalue | p.adjust | qvalue | geneID | Count | contains_NPPA | contains_NPPB |
| --- | --- | --- | --- | --- | --- | --- | --- | --- | --- | --- | --- | --- |
| robust_up | BP | GO:0010658 | striated muscle cell apoptotic process | 7/1235 | 38/10880 | 0.132906386784154 | 0.999997914989212 | 0.999997914989212 | MYOCD/MDK/SIRT4/CAMK2A/NOL3/HAND2/SIRT5 | 7 | FALSE | FALSE |
| robust_up | BP | GO:0007259 | cell surface receptor signaling pathway via JAK-STAT | 13/1235 | 82/10880 | 0.133701537493129 | 0.999997914989212 | 0.999997914989212 | CTF1/STAT4/OCIAD1/PARP14/PTPRC/WDR48/PARP9/ST | 13 | FALSE | FALSE |
| robust_up | BP | GO:0031110 | regulation of microtubule polymerization or depolymeriz | 13/1235 | 82/10880 | 0.133701537493129 | 0.999997914989212 | 0.999997914989212 | SKA2/SLAIN1/MAPRE3/PAK1/STMN1/MID1/EML2/PRUN | 13 | FALSE | FALSE |
| robust_up | BP | GO:0035051 | cardiocyte differentiation | 20/1235 | 136/10880 | 0.135635685505308 | 0.999997914989212 | 0.999997914989212 | MYOCD/RGS2/NPPA/FHOD3/MYL2/ACADM/TENM4/RGS | 20 | TRUE | FALSE |
| robust_up | BP | GO:1903557 | positive regulation of tumor necrosis factor superfamily | 12/1235 | 75/10880 | 0.138618392005334 | 0.999997914989212 | 0.999997914989212 | HSPB1/SPN/ADAM8/OAS3/PTPRC/OAS1/OAS2/CLU/SET | 12 | FALSE | FALSE |
| robust_up | BP | GO:0007288 | sperm axoneme assembly | 4/1235 | 18/10880 | 0.139415394493882 | 0.999997914989212 | 0.999997914989212 | TTLL1/BBS2/ZMYND12/BBOF1 | 4 | FALSE | FALSE |
| robust_up | BP | GO:0009119 | ribonucleoside metabolic process | 4/1235 | 18/10880 | 0.139415394493882 | 0.999997914989212 | 0.999997914989212 | HPRT1/ADA2/NT5E/MTAP | 4 | FALSE | FALSE |
| robust_up | BP | GO:0010224 | response to UV-B | 4/1235 | 18/10880 | 0.139415394493882 | 0.999997914989212 | 0.999997914989212 | MME/HMGN1/XPC/MSH2 | 4 | FALSE | FALSE |
| robust_up | BP | GO:0030318 | melanocyte differentiation | 4/1235 | 18/10880 | 0.139415394493882 | 0.999997914989212 | 0.999997914989212 | TYRP1/MEF2C/HPS4/KIT | 4 | FALSE | FALSE |
| robust_up | BP | GO:0106070 | regulation of adenylate cyclase-activating G protein-cou | 4/1235 | 18/10880 | 0.139415394493882 | 0.999997914989212 | 0.999997914989212 | ARRDC3/APLP1/NOS1/POMC | 4 | FALSE | FALSE |
| robust_up | BP | GO:1905709 | negative regulation of membrane permeability | 4/1235 | 18/10880 | 0.139415394493882 | 0.999997914989212 | 0.999997914989212 | IER3/NOL3/MPV17L/BAK1 | 4 | FALSE | FALSE |
| robust_up | BP | GO:0031348 | negative regulation of defense response | 26/1235 | 184/10880 | 0.140453816940105 | 0.999997914989212 | 0.999997914989212 | NLRX1/APOA1/PCBP2/SPN/ISG15/PSMB4/INPP5D/PRMT | 26 | FALSE | FALSE |
| robust_up | BP | GO:0043523 | regulation of neuron apoptotic process | 26/1235 | 184/10880 | 0.140453816940105 | 0.999997914989212 | 0.999997914989212 | BAX/CCND1/BBS10/SLC25A27/NMNAT1/ADAM8/NOS1/ | 26 | FALSE | FALSE |
| robust_up | BP | GO:0002702 | positive regulation of production of molecular mediato | 13/1235 | 83/10880 | 0.143046286434611 | 0.999997914989212 | 0.999997914989212 | TNFRSF4/PTPRC/B2M/KMT5C/MSH2/PMS2/RSAD2/TRA | 13 | FALSE | FALSE |
| robust_up | BP | GO:0046620 | regulation of organ growth | 11/1235 | 68/10880 | 0.143593194328141 | 0.999997914989212 | 0.999997914989212 | RGS2/CACNA2D2/RGS4/PAK1/SOD1/MAEL/MEF2C/FLVC | 11 | FALSE | FALSE |
| robust_up | BP | GO:0009165 | nucleotide biosynthetic process | 24/1235 | 169/10880 | 0.146109060282069 | 0.999997914989212 | 0.999997914989212 | NPPA/HPRT1/NDUFB8/CMPK2/NDUFV3/NMNAT1/NDUF | 24 | TRUE | FALSE |
| robust_up | BP | GO:0002504 | antigen processing and presentation of peptide or polysa | 5/1235 | 25/10880 | 0.146455023818127 | 0.999997914989212 | 0.999997914989212 | B2M/HLA-DMB/LGMN/CD74/HLA-DOA | 5 | FALSE | FALSE |
| robust_up | BP | GO:0009081 | branched-chain amino acid metabolic process | 5/1235 | 25/10880 | 0.146455023818127 | 0.999997914989212 | 0.999997914989212 | PCCB/IVD/DLD/HIBCH/ACAD8 | 5 | FALSE | FALSE |
| robust_up | BP | GO:0021591 | ventricular system development | 5/1235 | 25/10880 | 0.146455023818127 | 0.999997914989212 | 0.999997914989212 | DPCD/MNAT1/KDM2B/NME5/MBOAT7 | 5 | FALSE | FALSE |
| robust_up | BP | GO:0035767 | endothelial cell chemotaxis | 5/1235 | 25/10880 | 0.146455023818127 | 0.999997914989212 | 0.999997914989212 | SEMA5A/HSPB1/SMOC2/FGF1/LGMN | 5 | FALSE | FALSE |
| robust_up | BP | GO:0140861 | DNA repair-dependent chromatin remodeling | 5/1235 | 25/10880 | 0.146455023818127 | 0.999997914989212 | 0.999997914989212 | SIRT7/HDAC3/BABAM1/USP51/HDGFL2 | 5 | FALSE | FALSE |
| robust_up | BP | GO:0031640 | killing of cells of another organism | 7/1235 | 39/10880 | 0.14708673013113 | 0.999997914989212 | 0.999997914989212 | GSDMB/CXCL9/GBP1/HMGN2/GAPDH/POMC/TOR2A | 7 | FALSE | FALSE |
| robust_up | BP | GO:0098534 | centriole assembly | 7/1235 | 39/10880 | 0.14708673013113 | 0.999997914989212 | 0.999997914989212 | KIAA0753/CETN2/RTTN/CEP192/PLK2/PPP1R35/CNTROB | 7 | FALSE | FALSE |
| robust_up | BP | GO:0141061 | disruption of cell in another organism | 7/1235 | 39/10880 | 0.14708673013113 | 0.999997914989212 | 0.999997914989212 | GSDMB/CXCL9/GBP1/HMGN2/GAPDH/POMC/TOR2A | 7 | FALSE | FALSE |
| robust_up | BP | GO:0002577 | regulation of antigen processing and presentation | 3/1235 | 12/10880 | 0.147530723303328 | 0.999997914989212 | 0.999997914989212 | NOD1/CD74/HLA-DOA | 3 | FALSE | FALSE |
| robust_up | BP | GO:0006448 | regulation of translational elongation | 3/1235 | 12/10880 | 0.147530723303328 | 0.999997914989212 | 0.999997914989212 | SMYD5/METTL18/CPEB3 | 3 | FALSE | FALSE |
| robust_up | BP | GO:0009133 | nucleoside diphosphate biosynthetic process | 3/1235 | 12/10880 | 0.147530723303328 | 0.999997914989212 | 0.999997914989212 | CMPK2/GUK1/DHODH | 3 | FALSE | FALSE |
| robust_up | BP | GO:0009159 | deoxyribonucleoside monophosphate catabolic process | 3/1235 | 12/10880 | 0.147530723303328 | 0.999997914989212 | 0.999997914989212 | DNPH1/TYMP/NT5M | 3 | FALSE | FALSE |
| robust_up | BP | GO:0009437 | carnitine metabolic process | 3/1235 | 12/10880 | 0.147530723303328 | 0.999997914989212 | 0.999997914989212 | ACADM/CRAT/SLC22A4 | 3 | FALSE | FALSE |
| robust_up | BP | GO:0010310 | regulation of hydrogen peroxide metabolic process | 3/1235 | 12/10880 | 0.147530723303328 | 0.999997914989212 | 0.999997914989212 | ZNF205/MPV17L/SNCA | 3 | FALSE | FALSE |
| robust_up | BP | GO:0010958 | regulation of amino acid import across plasma membran | 3/1235 | 12/10880 | 0.147530723303328 | 0.999997914989212 | 0.999997914989212 | RGS2/RGS4/SLC43A2 | 3 | FALSE | FALSE |
| robust_up | BP | GO:0031054 | pre-miRNA processing | 3/1235 | 12/10880 | 0.147530723303328 | 0.999997914989212 | 0.999997914989212 | TRUB1/AGO4/AGO1 | 3 | FALSE | FALSE |
| robust_up | BP | GO:0031573 | mitotic intra-S DNA damage checkpoint signaling | 3/1235 | 12/10880 | 0.147530723303328 | 0.999997914989212 | 0.999997914989212 | XPC/MSH2/RAD9A | 3 | FALSE | FALSE |
| robust_up | BP | GO:0043649 | dicarboxylic acid catabolic process | 3/1235 | 12/10880 | 0.147530723303328 | 0.999997914989212 | 0.999997914989212 | DDO/QPRT/ADHFE1 | 3 | FALSE | FALSE |
| robust_up | BP | GO:0048070 | regulation of developmental pigmentation | 3/1235 | 12/10880 | 0.147530723303328 | 0.999997914989212 | 0.999997914989212 | BAX/BLOC1S5/HPS4 | 3 | FALSE | FALSE |
| robust_up | BP | GO:0051580 | regulation of neurotransmitter uptake | 3/1235 | 12/10880 | 0.147530723303328 | 0.999997914989212 | 0.999997914989212 | GFAP/NOS1/SNCA | 3 | FALSE | FALSE |
| robust_up | BP | GO:0061052 | negative regulation of cell growth involved in cardiac m | 3/1235 | 12/10880 | 0.147530723303328 | 0.999997914989212 | 0.999997914989212 | RGS2/RGS4/PAK1 | 3 | FALSE | FALSE |
| robust_up | BP | GO:0070212 | protein poly-ADP-ribosylation | 3/1235 | 12/10880 | 0.147530723303328 | 0.999997914989212 | 0.999997914989212 | PARP14/CASP1/PARP10 | 3 | FALSE | FALSE |
| robust_up | BP | GO:0120305 | regulation of pigmentation | 3/1235 | 12/10880 | 0.147530723303328 | 0.999997914989212 | 0.999997914989212 | BAX/BLOC1S5/HPS4 | 3 | FALSE | FALSE |
| robust_up | BP | GO:1900103 | positive regulation of endoplasmic reticulum unfolded p | 3/1235 | 12/10880 | 0.147530723303328 | 0.999997914989212 | 0.999997914989212 | BAX/BAK1/BBC3 | 3 | FALSE | FALSE |
| robust_up | BP | GO:1903789 | regulation of amino acid transmembrane transport | 3/1235 | 12/10880 | 0.147530723303328 | 0.999997914989212 | 0.999997914989212 | RGS2/RGS4/SLC43A2 | 3 | FALSE | FALSE |
| robust_up | BP | GO:1905209 | positive regulation of cardiocyte differentiation | 3/1235 | 12/10880 | 0.147530723303328 | 0.999997914989212 | 0.999997914989212 | MYOCD/MEF2C/TBX5 | 3 | FALSE | FALSE |
| robust_up | BP | GO:2000345 | regulation of hepatocyte proliferation | 3/1235 | 12/10880 | 0.147530723303328 | 0.999997914989212 | 0.999997914989212 | HPN/MDK/PTN | 3 | FALSE | FALSE |
| robust_up | BP | GO:0019226 | transmission of nerve impulse | 6/1235 | 32/10880 | 0.148134910640662 | 0.999997914989212 | 0.999997914989212 | JAM3/BBS10/TYMP/SOD1/PENK/ITGA2 | 6 | FALSE | FALSE |
| robust_up | BP | GO:0043331 | response to dsRNA | 6/1235 | 32/10880 | 0.148134910640662 | 0.999997914989212 | 0.999997914989212 | OAS3/OAS1/IFIT1/ZCCHC3/SLC22A4/IFIH1 | 6 | FALSE | FALSE |
| robust_up | BP | GO:0002312 | B cell activation involved in immune response | 10/1235 | 61/10880 | 0.148560325587025 | 0.999997914989212 | 0.999997914989212 | UNG/PARP3/PTPRC/KMT5C/MSH2/PMS2/DOCK10/PAXI | 10 | FALSE | FALSE |
| robust_up | BP | GO:0098661 | inorganic anion transmembrane transport | 10/1235 | 61/10880 | 0.148560325587025 | 0.999997914989212 | 0.999997914989212 | SLC25A27/SLC37A1/CLCN2/GABRE/MFSD8/SLC12A9/FXY | 10 | FALSE | FALSE |
| robust_up | BP | GO:0006839 | mitochondrial transport | 13/1235 | 84/10880 | 0.152734039556591 | 0.999997914989212 | 0.999997914989212 | SFXN5/BAX/TMEM14C/IER3/MTX2/ABCB8/ZNF205/CAM | 13 | FALSE | FALSE |
| robust_up | BP | GO:0035567 | non-canonical Wnt signaling pathway | 9/1235 | 54/10880 | 0.153413294286605 | 0.999997914989212 | 0.999997914989212 | DACT1/SFRP4/FZD1/MKS1/FZD2/FZD7/IFT80/CTHRC1/N | 9 | FALSE | FALSE |
| robust_up | BP | GO:0006303 | double-strand break repair via nonhomologous end joini | 11/1235 | 69/10880 | 0.154404091967121 | 0.999997914989212 | 0.999997914989212 | PARP3/PNKP/IFFO1/RHNO1/SETMAR/KMT5C/NUDT16L | 11 | FALSE | FALSE |
| robust_up | BP | GO:0000075 | cell cycle checkpoint signaling | 20/1235 | 139/10880 | 0.157883058013956 | 0.999997914989212 | 0.999997914989212 | CCND1/BRSK1/FBXO4/RPS27L/MAD2L1/TIPRL/PARP9/R | 20 | FALSE | FALSE |
| robust_up | BP | GO:0042100 | B cell proliferation | 8/1235 | 47/10880 | 0.157975939058613 | 0.999997914989212 | 0.999997914989212 | BAX/TNFRSF4/INPP5D/PTPRC/SHB/MEF2C/CD74/TCF3 | 8 | FALSE | FALSE |
| robust_up | BP | GO:0042490 | mechanoreceptor differentiation | 8/1235 | 47/10880 | 0.157975939058613 | 0.999997914989212 | 0.999997914989212 | TTC8/MKS1/SOD1/FZD2/SLITRK6/IFT20/ELMOD3/CTHRC | 8 | FALSE | FALSE |
| robust_up | BP | GO:0007093 | mitotic cell cycle checkpoint signaling | 15/1235 | 100/10880 | 0.158706458883678 | 0.999997914989212 | 0.999997914989212 | CCND1/BRSK1/RPS27L/MAD2L1/XPC/IER3/SYF2/CDK5R | 15 | FALSE | FALSE |
| robust_up | BP | GO:0001934 | positive regulation of protein phosphorylation | 23/1235 | 163/10880 | 0.159550943585725 | 0.999997914989212 | 0.999997914989212 | UNC119/ZNF268/IL34/CTF1/PARP14/PTPRC/PARP9/HDA | 23 | FALSE | FALSE |
| robust_up | BP | GO:0001556 | oocyte maturation | 4/1235 | 19/10880 | 0.161644903157292 | 0.999997914989212 | 0.999997914989212 | RAB24/SHB/PABPC1L/CCNB1 | 4 | FALSE | FALSE |
| robust_up | BP | GO:0001958 | endochondral ossification | 4/1235 | 19/10880 | 0.161644903157292 | 0.999997914989212 | 0.999997914989212 | EXT1/FGFR3/MEF2C/IFT80 | 4 | FALSE | FALSE |
| robust_up | BP | GO:0006123 | mitochondrial electron transport, cytochrome c to oxyg | 4/1235 | 19/10880 | 0.161644903157292 | 0.999997914989212 | 0.999997914989212 | COX7A2L/COX8A/COX5B/MT-CO3 | 4 | FALSE | FALSE |
| robust_up | BP | GO:0006244 | pyrimidine nucleotide catabolic process | 4/1235 | 19/10880 | 0.161644903157292 | 0.999997914989212 | 0.999997914989212 | UNG/TYMP/NT5M/DCTPP1 | 4 | FALSE | FALSE |
| robust_up | BP | GO:0009583 | detection of light stimulus | 4/1235 | 19/10880 | 0.161644903157292 | 0.999997914989212 | 0.999997914989212 | UNC119/PLEKHB1/FECH/SEMA5B | 4 | FALSE | FALSE |
| robust_up | BP | GO:0010804 | negative regulation of tumor necrosis factor-mediated s | 4/1235 | 19/10880 | 0.161644903157292 | 0.999997914989212 | 0.999997914989212 | APOA1/CCDC3/NOL3/CARD8 | 4 | FALSE | FALSE |
| robust_up | BP | GO:0033617 | mitochondrial cytochrome c oxidase assembly | 4/1235 | 19/10880 | 0.161644903157292 | 0.999997914989212 | 0.999997914989212 | COX18/COA3/COA5/SMIM20 | 4 | FALSE | FALSE |

| set | ONTOLOGY | ID | Description | GeneRatio | BgRatio | pvalue | p.adjust | qvalue | geneID | Count | contains_NPPA | contains_NPPB |
|---|---|---|---|---|---|---|---|---|---|---|---|---|
| robust_up | BP | GO:0036075 | replacement ossification | 4/1235 | 19/10880 | 0.161644903157292 | 0.999997914989212 | 0.999997914989212 | EXT1/FGFR3/MEF2C/IFT80 | 4 | FALSE | FALSE |
| robust_up | BP | GO:0050869 | negative regulation of B cell activation | 4/1235 | 19/10880 | 0.161644903157292 | 0.999997914989212 | 0.999997914989212 | HMGB3/PARP3/INPP5D/INHBA | 4 | FALSE | FALSE |
| robust_up | BP | GO:0051281 | positive regulation of release of sequestered calcium ion | 4/1235 | 19/10880 | 0.161644903157292 | 0.999997914989212 | 0.999997914989212 | BAX/THY1/CXCL9/SNCA | 4 | FALSE | FALSE |
| robust_up | BP | GO:0072663 | establishment of protein localization to peroxisome | 4/1235 | 19/10880 | 0.161644903157292 | 0.999997914989212 | 0.999997914989212 | PEX19/PEX1/PEX3/PEX12 | 4 | FALSE | FALSE |
| robust_up | BP | GO:0042181 | ketone biosynthetic process | 7/1235 | 40/10880 | 0.161947010780586 | 0.999997914989212 | 0.999997914989212 | CLCN2/RTN4IP1/INHBA/COQ8B/SCP2/SIRT5/COQ4 | 7 | FALSE | FALSE |
| robust_up | BP | GO:1902108 | regulation of mitochondrial membrane permeability inv[illegible] | 7/1235 | 40/10880 | 0.161947010780586 | 0.999997914989212 | 0.999997914989212 | BAX/IER3/ZNF205/CAMK2A/NOL3/MPV17L/BAK1 | 7 | FALSE | FALSE |
| robust_up | BP | GO:0061756 | leukocyte adhesion to vascular endothelial cell | 6/1235 | 33/10880 | 0.164784796622446 | 0.999997914989212 | 0.999997914989212 | SELL/PODXL2/EXT1/SPN/ITGA4/MDK | 6 | FALSE | FALSE |
| robust_up | BP | GO:0170034 | L-amino acid biosynthetic process | 6/1235 | 33/10880 | 0.164784796622446 | 0.999997914989212 | 0.999997914989212 | PYCR2/ALDH18A1/PSPH/MTAP/PYCR3/SERINC5 | 6 | FALSE | FALSE |
| robust_up | BP | GO:0170038 | proteinogenic amino acid biosynthetic process | 6/1235 | 33/10880 | 0.164784796622446 | 0.999997914989212 | 0.999997914989212 | PYCR2/ALDH18A1/PSPH/MTAP/PYCR3/SERINC5 | 6 | FALSE | FALSE |
| robust_up | BP | GO:0009264 | deoxyribonucleotide catabolic process | 5/1235 | 26/10880 | 0.165440460748437 | 0.999997914989212 | 0.999997914989212 | UNG/DNPH1/TYMP/NT5M/DCTPP1 | 5 | FALSE | FALSE |
| robust_up | BP | GO:0014075 | response to amine | 5/1235 | 26/10880 | 0.165440460748437 | 0.999997914989212 | 0.999997914989212 | RGS2/HPRT1/RGS4/SOD1/ITGA2 | 5 | FALSE | FALSE |
| robust_up | BP | GO:0030890 | positive regulation of B cell proliferation | 5/1235 | 26/10880 | 0.165440460748437 | 0.999997914989212 | 0.999997914989212 | TNFRSF4/PTPRC/MEF2C/CD74/TCF3 | 5 | FALSE | FALSE |
| robust_up | BP | GO:0031114 | regulation of microtubule depolymerization | 5/1235 | 26/10880 | 0.165440460748437 | 0.999997914989212 | 0.999997914989212 | MID1/CIB1/ARHGEF2/BBOF1/SPECC1L | 5 | FALSE | FALSE |
| robust_up | BP | GO:0046386 | deoxyribose phosphate catabolic process | 5/1235 | 26/10880 | 0.165440460748437 | 0.999997914989212 | 0.999997914989212 | UNG/DNPH1/TYMP/NT5M/DCTPP1 | 5 | FALSE | FALSE |
| robust_up | BP | GO:0000959 | mitochondrial RNA metabolic process | 9/1235 | 55/10880 | 0.166164562049912 | 0.999997914989212 | 0.999997914989212 | GTPBP3/C1QBP/TFB1M/MTERF1/EARS2/TARS2/CHCHD1 | 9 | FALSE | FALSE |
| robust_up | BP | GO:0010803 | regulation of tumor necrosis factor-mediated signaling | 9/1235 | 55/10880 | 0.166164562049912 | 0.999997914989212 | 0.999997914989212 | EXT1/APOA1/CCDC3/NOL3/CASP1/CASP8/TRAF2/TMC8 | 9 | FALSE | FALSE |
| robust_up | BP | GO:0033077 | T cell differentiation in thymus | 9/1235 | 55/10880 | 0.166164562049912 | 0.999997914989212 | 0.999997914989212 | SPN/RABL3/ADAM8/PTPRC/SOD1/B2M/FZD7/NKAP/CD7 | 9 | FALSE | FALSE |
| robust_up | BP | GO:0048525 | negative regulation of viral process | 9/1235 | 55/10880 | 0.166164562049912 | 0.999997914989212 | 0.999997914989212 | ISG15/OAS3/OAS1/OAS2/IFIT1/MX1/IFIH1/RSAD2/IL32 | 9 | FALSE | FALSE |
| robust_up | BP | GO:0009206 | purine ribonucleoside triphosphate biosynthetic process | 12/1235 | 78/10880 | 0.169811960704529 | 0.999997914989212 | 0.999997914989212 | NDUFB8/NDUFV3/NDUFB5/MT-ND4L/DNAJC30/NDUFB | 12 | FALSE | FALSE |
| robust_up | BP | GO:0009247 | glycolipid biosynthetic process | 10/1235 | 63/10880 | 0.172410876335433 | 0.999997914989212 | 0.999997914989212 | DPM1/B4GALNT1/GAL3ST3/PGAP3/PIGB/B3GALNT1/PI[illegible] | 10 | FALSE | FALSE |
| robust_up | BP | GO:0006817 | phosphate ion transport | 3/1235 | 13/10880 | 0.17646573004664 | 0.999997914989212 | 0.999997914989212 | SLC37A1/SFRP4/CRY2 | 3 | FALSE | FALSE |
| robust_up | BP | GO:0009080 | pyruvate family amino acid catabolic process | 3/1235 | 13/10880 | 0.17646573004664 | 0.999997914989212 | 0.999997914989212 | IVD/HIBCH/ACAD8 | 3 | FALSE | FALSE |
| robust_up | BP | GO:0021854 | hypothalamus development | 3/1235 | 13/10880 | 0.17646573004664 | 0.999997914989212 | 0.999997914989212 | BAX/UQCRQ/SRD5A1 | 3 | FALSE | FALSE |
| robust_up | BP | GO:0031115 | negative regulation of microtubule polymerization | 3/1235 | 13/10880 | 0.17646573004664 | 0.999997914989212 | 0.999997914989212 | STMN1/EML2/SNCA | 3 | FALSE | FALSE |
| robust_up | BP | GO:0036376 | sodium ion export across plasma membrane | 3/1235 | 13/10880 | 0.17646573004664 | 0.999997914989212 | 0.999997914989212 | NPPA/FXYD1/ATP1A3 | 3 | TRUE | FALSE |
| robust_up | BP | GO:0042983 | amyloid precursor protein biosynthetic process | 3/1235 | 13/10880 | 0.17646573004664 | 0.999997914989212 | 0.999997914989212 | NECAB3/ITM2C/NECAB1 | 3 | FALSE | FALSE |
| robust_up | BP | GO:0042984 | regulation of amyloid precursor protein biosynthetic pro | 3/1235 | 13/10880 | 0.17646573004664 | 0.999997914989212 | 0.999997914989212 | NECAB3/ITM2C/NECAB1 | 3 | FALSE | FALSE |
| robust_up | BP | GO:0071871 | response to epinephrine | 3/1235 | 13/10880 | 0.17646573004664 | 0.999997914989212 | 0.999997914989212 | PENK/SNCA/SRD5A1 | 3 | FALSE | FALSE |
| robust_up | BP | GO:0098883 | synapse pruning | 3/1235 | 13/10880 | 0.17646573004664 | 0.999997914989212 | 0.999997914989212 | PLXNC1/KCNK13/SARM1 | 3 | FALSE | FALSE |
| robust_up | BP | GO:1901029 | negative regulation of mitochondrial outer membrane p[illegible] | 3/1235 | 13/10880 | 0.17646573004664 | 0.999997914989212 | 0.999997914989212 | IER3/MPV17L/BAK1 | 3 | FALSE | FALSE |
| robust_up | BP | GO:0032787 | monocarboxylic acid metabolic process | 56/1235 | 436/10880 | 0.176466845664506 | 0.999997914989212 | 0.999997914989212 | TYRP1/HSD17B12/TYSND1/EHHADH/ACOT1/GATM/ACA | 56 | FALSE | FALSE |
| robust_up | BP | GO:0006754 | ATP biosynthetic process | 11/1235 | 71/10880 | 0.177215266066607 | 0.999997914989212 | 0.999997914989212 | NDUFB8/NDUFV3/NDUFB5/MT-ND4L/DNAJC30/NDUFB | 11 | FALSE | FALSE |
| robust_up | BP | GO:0042311 | vasodilation | 7/1235 | 41/10880 | 0.177449183300943 | 0.999997914989212 | 0.999997914989212 | EXT1/RGS2/NPPA/BBS2/NOS1/S100A1/SOD1 | 7 | TRUE | FALSE |
| robust_up | BP | GO:0045685 | regulation of glial cell differentiation | 7/1235 | 41/10880 | 0.177449183300943 | 0.999997914989212 | 0.999997914989212 | IL34/TENM4/CLCN2/MDK/PTN/DUSP15/BIN1 | 7 | FALSE | FALSE |
| robust_up | BP | GO:0098930 | axonal transport | 9/1235 | 56/10880 | 0.179396281492296 | 0.999997914989212 | 0.999997914989212 | HSPB1/AP3M2/BLOC1S5/DLG2/UCHL1/KIF1A/SOD1/BLC | 9 | FALSE | FALSE |
| robust_up | BP | GO:0009145 | purine nucleoside triphosphate biosynthetic process | 12/1235 | 79/10880 | 0.180921310700507 | 0.999997914989212 | 0.999997914989212 | NDUFB8/NDUFV3/NDUFB5/MT-ND4L/DNAJC30/NDUFB | 12 | FALSE | FALSE |
| robust_up | BP | GO:0015698 | inorganic anion transport | 12/1235 | 79/10880 | 0.180921310700507 | 0.999997914989212 | 0.999997914989212 | SLC25A27/SLC37A1/SFRP4/CLCN2/GABRE/MFSD8/CRY2/ | 12 | FALSE | FALSE |
| robust_up | BP | GO:0042327 | positive regulation of phosphorylation | 25/1235 | 182/10880 | 0.181086888388579 | 0.999997914989212 | 0.999997914989212 | UNC119/ZNF268/IL34/CTF1/PARP14/PTPRC/APLN/PARP | 25 | FALSE | FALSE |
| robust_up | BP | GO:0070507 | regulation of microtubule cytoskeleton organization | 19/1235 | 134/10880 | 0.181695696217857 | 0.999997914989212 | 0.999997914989212 | SKA2/MAP6/BICD1/PARP3/ATAT1/SLAIN1/MAPRE3/PAK | 19 | FALSE | FALSE |
| robust_up | BP | GO:0031396 | regulation of protein ubiquitination | 23/1235 | 166/10880 | 0.18185093473336 | 0.999997914989212 | 0.999997914989212 | BEX4/ARRDC3/BEX1/FBXO4/ISG15/MAD2L1/RCHY1/WD | 23 | FALSE | FALSE |
| robust_up | BP | GO:0006664 | glycolipid metabolic process | 13/1235 | 87/10880 | 0.183772840383664 | 0.999997914989212 | 0.999997914989212 | BAX/DPM1/B4GALNT1/GAL3ST3/PGAP3/MFSD8/PIGB/B | 13 | FALSE | FALSE |
| robust_up | BP | GO:1903509 | liposaccharide metabolic process | 13/1235 | 87/10880 | 0.183772840383664 | 0.999997914989212 | 0.999997914989212 | BAX/DPM1/B4GALNT1/GAL3ST3/PGAP3/MFSD8/PIGB/B | 13 | FALSE | FALSE |
| robust_up | BP | GO:0007129 | homologous chromosome pairing at meiosis | 4/1235 | 20/10880 | 0.185050512678423 | 0.999997914989212 | 0.999997914989212 | AGO4/SIRT7/MAEL/MCMDC2 | 4 | FALSE | FALSE |
| robust_up | BP | GO:0010971 | positive regulation of G2/M transition of mitotic cell cycl | 4/1235 | 20/10880 | 0.185050512678423 | 0.999997914989212 | 0.999997914989212 | CCND1/CDC25A/MTA3/CCNB1 | 4 | FALSE | FALSE |
| robust_up | BP | GO:0019985 | translesion synthesis | 4/1235 | 20/10880 | 0.185050512678423 | 0.999997914989212 | 0.999997914989212 | POLI/RCHY1/PRIMPOL/PARP10 | 4 | FALSE | FALSE |
| robust_up | BP | GO:0021680 | cerebellar Purkinje cell layer development | 4/1235 | 20/10880 | 0.185050512678423 | 0.999997914989212 | 0.999997914989212 | TTLL1/SEZ6L/COQ8B/UQCRQ | 4 | FALSE | FALSE |
| robust_up | BP | GO:0072529 | pyrimidine-containing compound catabolic process | 4/1235 | 20/10880 | 0.185050512678423 | 0.999997914989212 | 0.999997914989212 | UNG/TYMP/NT5M/DCTPP1 | 4 | FALSE | FALSE |
| robust_up | BP | GO:1904037 | positive regulation of epithelial cell apoptotic process | 4/1235 | 20/10880 | 0.185050512678423 | 0.999997914989212 | 0.999997914989212 | BAX/SFRP4/HDAC3/RBX1 | 4 | FALSE | FALSE |
| robust_up | BP | GO:0016339 | calcium-dependent cell-cell adhesion via plasma membr | 5/1235 | 27/10880 | 0.185335145449719 | 0.999997914989212 | 0.999997914989212 | SELL/PCDHB14/CDH24/PCDHB5/PCDH12 | 5 | FALSE | FALSE |
| robust_up | BP | GO:0017145 | stem cell division | 5/1235 | 27/10880 | 0.185335145449719 | 0.999997914989212 | 0.999997914989212 | EXT1/SMYD5/NAP1L2/FZD7/NDUFS6 | 5 | FALSE | FALSE |
| robust_up | BP | GO:0045776 | negative regulation of blood pressure | 5/1235 | 27/10880 | 0.185335145449719 | 0.999997914989212 | 0.999997914989212 | NPPA/NOS1/APLN/IER3/VEGFC | 5 | TRUE | FALSE |
| robust_up | BP | GO:1901293 | nucleoside phosphate biosynthetic process | 33/1235 | 248/10880 | 0.187593978258683 | 0.999997914989212 | 0.999997914989212 | HSD17B12/NPPA/HPRT1/NDUFB8/PPCS/CMPK2/NDUFV | 33 | TRUE | FALSE |
| robust_up | BP | GO:0050777 | negative regulation of immune response | 21/1235 | 151/10880 | 0.190316726661283 | 0.999997914989212 | 0.999997914989212 | NLRX1/SPN/PARP3/ISG15/PSMB4/INPP5D/SMIM30/NLR | 21 | FALSE | FALSE |
| robust_up | BP | GO:0010660 | regulation of muscle cell apoptotic process | 9/1235 | 57/10880 | 0.193084787011759 | 0.999997914989212 | 0.999997914989212 | MYOCD/ESR1/MDK/RBM10/SIRT4/CAMK2A/NOL3/HAN[illegible] | 9 | FALSE | FALSE |
| robust_up | BP | GO:0001932 | regulation of protein phosphorylation | 38/1235 | 290/10880 | 0.193238023047011 | 0.999997914989212 | 0.999997914989212 | HSPB1/UNC119/NPPA/ZNF268/THY1/IL34/CTF1/PKIA/ | 38 | TRUE | FALSE |
| robust_up | BP | GO:0001541 | ovarian follicle development | 7/1235 | 42/10880 | 0.193551476827808 | 0.999997914989212 | 0.999997914989212 | BAX/GAS2/ESR1/SOD1/GNRH1/INHBA/KIT | 7 | FALSE | FALSE |
| robust_up | BP | GO:0046365 | monosaccharide catabolic process | 7/1235 | 42/10880 | 0.193551476827808 | 0.999997914989212 | 0.999997914989212 | PFKL/MPI/GLB1L/RBKS/HSD17B14/TKFC/GALE | 7 | FALSE | FALSE |
| robust_up | BP | GO:0032886 | regulation of microtubule-based process | 26/1235 | 192/10880 | 0.19515246351255 | 0.999997914989212 | 0.999997914989212 | SKA2/MAP6/BICD1/BBS2/PARP3/FNTB/ATAT1/CCDC40/ | 26 | FALSE | FALSE |
| robust_up | BP | GO:0030183 | B cell differentiation | 14/1235 | 96/10880 | 0.196492001681267 | 0.999997914989212 | 0.999997914989212 | HDAC9/BAX/HMGB3/RABL3/INPP5D/ITGA4/PTPRC/MSH | 14 | FALSE | FALSE |
| robust_up | BP | GO:0006661 | phosphatidylinositol biosynthetic process | 15/1235 | 104/10880 | 0.197734235024644 | 0.999997914989212 | 0.999997914989212 | DPM1/BPNT1/EFR3A/DGKE/INPP5D/PIP5K1A/PGAP3/PI[illegible] | 15 | FALSE | FALSE |
| robust_up | BP | GO:0008277 | regulation of G protein-coupled receptor signaling path | 16/1235 | 112/10880 | 0.198567205282509 | 0.999997914989212 | 0.999997914989212 | RGS2/ARRDC3/BICD1/APLP1/HOMER2/NOS1/ULK4/AP | 16 | FALSE | FALSE |
| robust_up | BP | GO:0009152 | purine ribonucleotide biosynthetic process | 16/1235 | 112/10880 | 0.198567205282509 | 0.999997914989212 | 0.999997914989212 | NPPA/HPRT1/NDUFB8/NDUFV3/NDUFB5/GUK1/MT-ND4 | 16 | TRUE | FALSE |

| set | ONTOLOGY | ID | Description | GeneRatio | BgRatio | pvalue | p.adjust | qvalue | geneID | Count | contains_NPPA | contains_NPPB |
| --- | --- | --- | --- | --- | --- | --- | --- | --- | --- | --- | --- | --- |
| robust_up | BP | GO:0017004 | cytochrome complex assembly | 6/1235 | 35/10880 | 0.200272630504064 | 0.999997914989212 | 0.999997914989212 | COX18/UQCC2/COA3/COA5/SMIM20/MT-CO3 | 6 | FALSE | FALSE |
| robust_up | BP | GO:1904427 | positive regulation of calcium ion transmembrane transp | 6/1235 | 35/10880 | 0.200272630504064 | 0.999997914989212 | 0.999997914989212 | BAX/THY1/CXCL9/TOR2A/BAK1/SNCA | 6 | FALSE | FALSE |
| robust_up | BP | GO:0032760 | positive regulation of tumor necrosis factor production | 11/1235 | 73/10880 | 0.201515877068301 | 0.999997914989212 | 0.999997914989212 | HSPB1/SPN/OAS3/PTPRC/OAS1/OAS2/CLU/SETD4/IFIH | 11 | FALSE | FALSE |
| robust_up | BP | GO:1903321 | negative regulation of protein modification by small pro | 11/1235 | 73/10880 | 0.201515877068301 | 0.999997914989212 | 0.999997914989212 | HMG20A/BEX4/BEX1/ISG15/MAD2L1/SIRT7/IVNS1ABP/ | 11 | FALSE | FALSE |
| robust_up | BP | GO:0007601 | visual perception | 12/1235 | 81/10880 | 0.204133321938701 | 0.999997914989212 | 0.999997914989212 | UNC119/IRX5/BBS10/GJA3/BBS2/SEMA5B/EML2/CNNM | 12 | FALSE | FALSE |
| robust_up | BP | GO:0050953 | sensory perception of light stimulus | 12/1235 | 81/10880 | 0.204133321938701 | 0.999997914989212 | 0.999997914989212 | UNC119/IRX5/BBS10/GJA3/BBS2/SEMA5B/EML2/CNNM | 12 | FALSE | FALSE |
| robust_up | BP | GO:0042596 | fear response | 5/1235 | 28/10880 | 0.206042931610916 | 0.999997914989212 | 0.999997914989212 | EXT1/VDAC3/MDK/PENK/MEF2C | 5 | FALSE | FALSE |
| robust_up | BP | GO:0050931 | pigment cell differentiation | 5/1235 | 28/10880 | 0.206042931610916 | 0.999997914989212 | 0.999997914989212 | TYRP1/BLOC1S5/MEF2C/HPS4/KIT | 5 | FALSE | FALSE |
| robust_up | BP | GO:0062098 | regulation of programmed necrotic cell death | 5/1235 | 28/10880 | 0.206042931610916 | 0.999997914989212 | 0.999997914989212 | NOL3/CASP8/ARHGEF2/CASP6/MUTYH | 5 | FALSE | FALSE |
| robust_up | BP | GO:0000212 | meiotic spindle organization | 3/1235 | 14/10880 | 0.206784830154837 | 0.999997914989212 | 0.999997914989212 | SKA2/KATNAL2/TUBG2 | 3 | FALSE | FALSE |
| robust_up | BP | GO:0006264 | mitochondrial DNA replication | 3/1235 | 14/10880 | 0.206784830154837 | 0.999997914989212 | 0.999997914989212 | PRIMPOL/POLG2/MGME1 | 3 | FALSE | FALSE |
| robust_up | BP | GO:0006285 | base-excision repair, AP site formation | 3/1235 | 14/10880 | 0.206784830154837 | 0.999997914989212 | 0.999997914989212 | UNG/RBX1/MUTYH | 3 | FALSE | FALSE |
| robust_up | BP | GO:0010522 | regulation of calcium ion transport into cytosol | 3/1235 | 14/10880 | 0.206784830154837 | 0.999997914989212 | 0.999997914989212 | BAX/NOS1/BAK1 | 3 | FALSE | FALSE |
| robust_up | BP | GO:0021756 | striatum development | 3/1235 | 14/10880 | 0.206784830154837 | 0.999997914989212 | 0.999997914989212 | HPRT1/BBS2/INHBA | 3 | FALSE | FALSE |
| robust_up | BP | GO:0035720 | intraciliary anterograde transport | 3/1235 | 14/10880 | 0.206784830154837 | 0.999997914989212 | 0.999997914989212 | IFT22/IFT20/IFT80 | 3 | FALSE | FALSE |
| robust_up | BP | GO:0035864 | response to potassium ion | 3/1235 | 14/10880 | 0.206784830154837 | 0.999997914989212 | 0.999997914989212 | DLG2/SOD1/GNRH1 | 3 | FALSE | FALSE |
| robust_up | BP | GO:0042537 | benzene-containing compound metabolic process | 3/1235 | 14/10880 | 0.206784830154837 | 0.999997914989212 | 0.999997914989212 | ACAA1/FAH/EPHX2 | 3 | FALSE | FALSE |
| robust_up | BP | GO:0042744 | hydrogen peroxide catabolic process | 3/1235 | 14/10880 | 0.206784830154837 | 0.999997914989212 | 0.999997914989212 | PXDNL/PRDX3/SNCA | 3 | FALSE | FALSE |
| robust_up | BP | GO:0043248 | proteasome assembly | 3/1235 | 14/10880 | 0.206784830154837 | 0.999997914989212 | 0.999997914989212 | PSMD10/PSMD9/SEM1 | 3 | FALSE | FALSE |
| robust_up | BP | GO:0045061 | thymic T cell selection | 3/1235 | 14/10880 | 0.206784830154837 | 0.999997914989212 | 0.999997914989212 | SPN/PTPRC/CD74 | 3 | FALSE | FALSE |
| robust_up | BP | GO:0045932 | negative regulation of muscle contraction | 3/1235 | 14/10880 | 0.206784830154837 | 0.999997914989212 | 0.999997914989212 | RGS2/SOD1/BIN1 | 3 | FALSE | FALSE |
| robust_up | BP | GO:0046629 | gamma-delta T cell activation | 3/1235 | 14/10880 | 0.206784830154837 | 0.999997914989212 | 0.999997914989212 | JAML/TCF7/PTPRC | 3 | FALSE | FALSE |
| robust_up | BP | GO:0050974 | detection of mechanical stimulus involved in sensory pe | 3/1235 | 14/10880 | 0.206784830154837 | 0.999997914989212 | 0.999997914989212 | HPN/KIT/ITGA2 | 3 | FALSE | FALSE |
| robust_up | BP | GO:0051702 | biological process involved in interaction with symbiont | 3/1235 | 14/10880 | 0.206784830154837 | 0.999997914989212 | 0.999997914989212 | GSDMB/GAPDH/POMC | 3 | FALSE | FALSE |
| robust_up | BP | GO:0055012 | ventricular cardiac muscle cell differentiation | 3/1235 | 14/10880 | 0.206784830154837 | 0.999997914989212 | 0.999997914989212 | MYOCD/MEF2C/CCNB1 | 3 | FALSE | FALSE |
| robust_up | BP | GO:0060546 | negative regulation of necroptotic process | 3/1235 | 14/10880 | 0.206784830154837 | 0.999997914989212 | 0.999997914989212 | CASP8/ARHGEF2/MUTYH | 3 | FALSE | FALSE |
| robust_up | BP | GO:0061323 | cell proliferation involved in heart morphogenesis | 3/1235 | 14/10880 | 0.206784830154837 | 0.999997914989212 | 0.999997914989212 | MKS1/HAND2/TBX5 | 3 | FALSE | FALSE |
| robust_up | BP | GO:1902514 | regulation of calcium ion transmembrane transport via h | 3/1235 | 14/10880 | 0.206784830154837 | 0.999997914989212 | 0.999997914989212 | NPPA/NOS1/BIN1 | 3 | TRUE | FALSE |
| robust_up | BP | GO:1902916 | positive regulation of protein polyubiquitination | 3/1235 | 14/10880 | 0.206784830154837 | 0.999997914989212 | 0.999997914989212 | FBXO4/UBE2D1/SKP2 | 3 | FALSE | FALSE |
| robust_up | BP | GO:1904507 | positive regulation of telomere maintenance in respon | 3/1235 | 14/10880 | 0.206784830154837 | 0.999997914989212 | 0.999997914989212 | RUVBL1/TFPT/INO80C | 3 | FALSE | FALSE |
| robust_up | BP | GO:1905906 | regulation of amyloid fibril formation | 3/1235 | 14/10880 | 0.206784830154837 | 0.999997914989212 | 0.999997914989212 | PFDN4/PFDN2/CLU | 3 | FALSE | FALSE |
| robust_up | BP | GO:2000136 | regulation of cell proliferation involved in heart morpho | 3/1235 | 14/10880 | 0.206784830154837 | 0.999997914989212 | 0.999997914989212 | MKS1/HAND2/TBX5 | 3 | FALSE | FALSE |
| robust_up | BP | GO:0002262 | myeloid cell homeostasis | 21/1235 | 153/10880 | 0.207268339863875 | 0.999997914989212 | 0.999997914989212 | TSPAN9/JAM3/BAX/FECH/TMEM14C/ISG15/INPP5D/AN | 21 | FALSE | FALSE |
| robust_up | BP | GO:0061008 | hepaticobiliary system development | 16/1235 | 113/10880 | 0.208601310738059 | 0.999997914989212 | 0.999997914989212 | CCND1/PPDPF/HPN/ACADM/RHBDD3/CCDC40/HNRNPD | 16 | FALSE | FALSE |
| robust_up | BP | GO:0035265 | organ growth | 18/1235 | 129/10880 | 0.208663799377815 | 0.999997914989212 | 0.999997914989212 | EXT1/RGS2/NPPA/CACNA2D2/TENM4/RGS4/ESR1/PAK1 | 18 | TRUE | FALSE |
| robust_up | BP | GO:0042445 | hormone metabolic process | 18/1235 | 129/10880 | 0.208663799377815 | 0.999997914989212 | 0.999997914989212 | HSD17B12/DDO/HPN/MME/CHST10/DIO2/CLCN2/PNPLA | 18 | FALSE | FALSE |
| robust_up | BP | GO:1902600 | proton transmembrane transport | 18/1235 | 129/10880 | 0.208663799377815 | 0.999997914989212 | 0.999997914989212 | SLC25A27/COX7A2L/NDUFB8/NDUFV3/COX8A/GHITM/ | 18 | FALSE | FALSE |
| robust_up | BP | GO:0001911 | negative regulation of leukocyte mediated cytotoxicity | 4/1235 | 21/10880 | 0.209465268834741 | 0.999997914989212 | 0.999997914989212 | INPP5D/PTPRC/HLA-B/KLRD1 | 4 | FALSE | FALSE |
| robust_up | BP | GO:0002701 | negative regulation of production of molecular mediato | 4/1235 | 21/10880 | 0.209465268834741 | 0.999997914989212 | 0.999997914989212 | NLRX1/APOA1/PARP3/CUEDC2 | 4 | FALSE | FALSE |
| robust_up | BP | GO:0003283 | atrial septum development | 4/1235 | 21/10880 | 0.209465268834741 | 0.999997914989212 | 0.999997914989212 | DAND5/MDM4/TBX5/NPHP3 | 4 | FALSE | FALSE |
| robust_up | BP | GO:0003416 | endochondral bone growth | 4/1235 | 21/10880 | 0.209465268834741 | 0.999997914989212 | 0.999997914989212 | EXT1/FGFR3/IFT80/COL27A1 | 4 | FALSE | FALSE |
| robust_up | BP | GO:0015919 | peroxisomal membrane transport | 4/1235 | 21/10880 | 0.209465268834741 | 0.999997914989212 | 0.999997914989212 | PEX19/PEX1/PEX3/PEX12 | 4 | FALSE | FALSE |
| robust_up | BP | GO:0030262 | apoptotic nuclear changes | 4/1235 | 21/10880 | 0.209465268834741 | 0.999997914989212 | 0.999997914989212 | BAX/NMNAT1/BLCAP/CDK5RAP3 | 4 | FALSE | FALSE |
| robust_up | BP | GO:0031167 | rRNA methylation | 4/1235 | 21/10880 | 0.209465268834741 | 0.999997914989212 | 0.999997914989212 | ZCCHC4/TFB1M/SPOUT1/MRM2 | 4 | FALSE | FALSE |
| robust_up | BP | GO:0032042 | mitochondrial DNA metabolic process | 4/1235 | 21/10880 | 0.209465268834741 | 0.999997914989212 | 0.999997914989212 | SESN2/PRIMPOL/POLG2/MGME1 | 4 | FALSE | FALSE |
| robust_up | BP | GO:0032091 | negative regulation of protein binding | 4/1235 | 21/10880 | 0.209465268834741 | 0.999997914989212 | 0.999997914989212 | BAX/ITGA4/DNAJB2/TMC8 | 4 | FALSE | FALSE |
| robust_up | BP | GO:0034505 | tooth mineralization | 4/1235 | 21/10880 | 0.209465268834741 | 0.999997914989212 | 0.999997914989212 | ASPN/WLS/CNNM4/ITGB6 | 4 | FALSE | FALSE |
| robust_up | BP | GO:0042278 | purine nucleoside metabolic process | 4/1235 | 21/10880 | 0.209465268834741 | 0.999997914989212 | 0.999997914989212 | HPRT1/ADA2/NT5E/MTAP | 4 | FALSE | FALSE |
| robust_up | BP | GO:0043574 | peroxisomal transport | 4/1235 | 21/10880 | 0.209465268834741 | 0.999997914989212 | 0.999997914989212 | PEX19/PEX1/PEX3/PEX12 | 4 | FALSE | FALSE |
| robust_up | BP | GO:0060402 | calcium ion transport into cytosol | 4/1235 | 21/10880 | 0.209465268834741 | 0.999997914989212 | 0.999997914989212 | BAX/NOS1/BAK1/CACNB3 | 4 | FALSE | FALSE |
| robust_up | BP | GO:0065005 | protein-lipid complex assembly | 4/1235 | 21/10880 | 0.209465268834741 | 0.999997914989212 | 0.999997914989212 | PRKACB/APOA1/FECH/BIN1 | 4 | FALSE | FALSE |
| robust_up | BP | GO:1901028 | regulation of mitochondrial outer membrane permeabili | 4/1235 | 21/10880 | 0.209465268834741 | 0.999997914989212 | 0.999997914989212 | IER3/ZNF205/MPV17L/BAK1 | 4 | FALSE | FALSE |
| robust_up | BP | GO:1902914 | regulation of protein polyubiquitination | 4/1235 | 21/10880 | 0.209465268834741 | 0.999997914989212 | 0.999997914989212 | FBXO4/UBE2D1/PARP10/SKP2 | 4 | FALSE | FALSE |
| robust_up | BP | GO:0055021 | regulation of cardiac muscle tissue growth | 7/1235 | 43/10880 | 0.210208936469074 | 0.999997914989212 | 0.999997914989212 | RGS2/RGS4/PAK1/MEF2C/TBX5/CCNB1/COL14A1 | 7 | FALSE | FALSE |
| robust_up | BP | GO:0141060 | disruption of anatomical structure in another organism | 7/1235 | 43/10880 | 0.210208936469074 | 0.999997914989212 | 0.999997914989212 | GSDMB/CXCL9/GBP1/HMGN2/GAPDH/POMC/TOR2A | 7 | FALSE | FALSE |
| robust_up | BP | GO:1904019 | epithelial cell apoptotic process | 10/1235 | 66/10880 | 0.211280229815973 | 0.999997914989212 | 0.999997914989212 | BAX/SFRP4/ESR1/MDK/HDAC3/RBX1/HAND2/TMEM258 | 10 | FALSE | FALSE |
| robust_up | BP | GO:0002697 | regulation of immune effector process | 30/1235 | 227/10880 | 0.212014922295618 | 0.999997914989212 | 0.999997914989212 | NLRX1/APOA1/TNFRSF4/SPN/PARP3/INPP5D/PTPRC/DD | 30 | FALSE | FALSE |
| robust_up | BP | GO:0006367 | transcription initiation at RNA polymerase II promoter | 22/1235 | 162/10880 | 0.215020606923456 | 0.999997914989212 | 0.999997914989212 | MYOCD/MED11/MNAT1/GTF2E1/ESR1/SIRT7/GTF2F2/IN | 22 | FALSE | FALSE |
| robust_up | BP | GO:0009636 | response to toxic substance | 22/1235 | 162/10880 | 0.215020606923456 | 0.999997914989212 | 0.999997914989212 | SCN2B/BAX/FECH/PXDNL/SLC30A1/IPCEF1/SOD1/ADH5 | 22 | FALSE | FALSE |
| robust_up | BP | GO:0051348 | negative regulation of transferase activity | 12/1235 | 82/10880 | 0.21620734212937 | 0.999997914989212 | 0.999997914989212 | NPPA/THY1/PKIA/MAD2L1/PTPRC/SRCIN1/GADD45A/PR | 12 | TRUE | FALSE |
| robust_up | BP | GO:0032608 | interferon-beta production | 8/1235 | 51/10880 | 0.217013516516521 | 0.999997914989212 | 0.999997914989212 | NLRX1/ISG15/OAS3/OAS1/OAS2/IRF7/IFIH1/HMGB2 | 8 | FALSE | FALSE |
| robust_up | BP | GO:0032648 | regulation of interferon-beta production | 8/1235 | 51/10880 | 0.217013516516521 | 0.999997914989212 | 0.999997914989212 | NLRX1/ISG15/OAS3/OAS1/OAS2/IRF7/IFIH1/HMGB2 | 8 | FALSE | FALSE |

| set | ONTOLOGY | ID | Description | GeneRatio | BgRatio | pvalue | p.adjust | qvalue | geneID | Count | contains_NPPA | contains_NPPB |
|---|---|---|---|---|---|---|---|---|---|---|---|---|
| robust_up | BP | GO:0060760 | positive regulation of response to cytokine stimulus | 8/1235 | 51/10880 | 0.217013516516521 | 0.999997914989212 | 0.999997914989212 | NLRC5/PARP14/PARP9/IRF7/CASP1/IFIH1/TRAF2/CD74 | 8 | FALSE | FALSE |
| robust_up | BP | GO:0008584 | male gonad development | 13/1235 | 90/10880 | 0.217557415888885 | 0.999997914989212 | 0.999997914989212 | BAX/CCND1/AGO4/WDR48/ESR1/ACVR2A/MSH2/INHBA | 13 | FALSE | FALSE |
| robust_up | BP | GO:0002819 | regulation of adaptive immune response | 18/1235 | 130/10880 | 0.218242834242637 | 0.999997914989212 | 0.999997914989212 | SPN/PARP3/PTPRC/B2M/IRF7/AKIRIN2/KMT5C/MSH2/P | 18 | FALSE | FALSE |
| robust_up | BP | GO:0048066 | developmental pigmentation | 6/1235 | 36/10880 | 0.218983972125532 | 0.999997914989212 | 0.999997914989212 | TYRP1/BAX/BLOC1S5/MEF2C/HPS4/KIT | 6 | FALSE | FALSE |
| robust_up | BP | GO:0051100 | negative regulation of binding | 6/1235 | 36/10880 | 0.218983972125532 | 0.999997914989212 | 0.999997914989212 | BAX/PEX19/ITGA4/SUMO1/DNAJB2/TMC8 | 6 | FALSE | FALSE |
| robust_up | BP | GO:0061001 | regulation of dendritic spine morphogenesis | 6/1235 | 36/10880 | 0.218983972125532 | 0.999997914989212 | 0.999997914989212 | CAMK2B/MAPRE3/SLC30A1/KIF1A/SRCIN1/ARHGAP33 | 6 | FALSE | FALSE |
| robust_up | BP | GO:0006821 | chloride transport | 9/1235 | 59/10880 | 0.22172762964986 | 0.999997914989212 | 0.999997914989212 | SLC25A27/CLCN2/GABRE/MFSD8/SLC12A9/FXYD1/SLC2 | 9 | FALSE | FALSE |
| robust_up | BP | GO:0033673 | negative regulation of kinase activity | 10/1235 | 67/10880 | 0.224979396798897 | 0.999997914989212 | 0.999997914989212 | NPPA/THY1/PKIA/PTPRC/SRCIN1/GADD45A/PRDX3/CDK | 10 | TRUE | FALSE |
| robust_up | BP | GO:0048640 | negative regulation of developmental growth | 10/1235 | 67/10880 | 0.224979396798897 | 0.999997914989212 | 0.999997914989212 | SEMA5A/RGS2/BBS2/RGS4/PAK1/EPHA7/FGFR3/TBX5/ | 10 | FALSE | FALSE |
| robust_up | BP | GO:0051153 | regulation of striated muscle cell differentiation | 10/1235 | 67/10880 | 0.224979396798897 | 0.999997914989212 | 0.999997914989212 | HDAC9/MYOCD/RGS2/RGS4/PAK1/HDAC3/FZD7/MEF2C | 10 | FALSE | FALSE |
| robust_up | BP | GO:0002699 | positive regulation of immune effector process | 20/1235 | 147/10880 | 0.226059341768181 | 0.999997914989212 | 0.999997914989212 | TNFRSF4/PTPRC/DDX60/B2M/POMC/KMT5C/SHB/MSH2 | 20 | FALSE | FALSE |
| robust_up | BP | GO:0007254 | JNK cascade | 19/1235 | 139/10880 | 0.227101620519288 | 0.999997914989212 | 0.999997914989212 | MDFIC/RGS2/NPPA/MTURN/NRK/EDA2R/DACT1/ULK4/ | 19 | TRUE | FALSE |
| robust_up | BP | GO:0019080 | viral gene expression | 11/1235 | 75/10880 | 0.227171086289374 | 0.999997914989212 | 0.999997914989212 | MDFIC/PCBP2/EIF2D/DENR/SPCS1/OAZ2/PARP9/IFIT1/ | 11 | FALSE | FALSE |
| robust_up | BP | GO:0035384 | thioester biosynthetic process | 7/1235 | 44/10880 | 0.227373968620675 | 0.999997914989212 | 0.999997914989212 | HSD17B12/PPCS/ACSL6/DLD/SIRT4/CBR4/SNCA | 7 | FALSE | FALSE |
| robust_up | BP | GO:0048489 | synaptic vesicle transport | 7/1235 | 44/10880 | 0.227373968620675 | 0.999997914989212 | 0.999997914989212 | LIN7B/AP3M2/BLOC1S5/MX2/BLOC1S4/MX1/SNCA | 7 | FALSE | FALSE |
| robust_up | BP | GO:0071616 | acyl-CoA biosynthetic process | 7/1235 | 44/10880 | 0.227373968620675 | 0.999997914989212 | 0.999997914989212 | HSD17B12/PPCS/ACSL6/DLD/SIRT4/CBR4/SNCA | 7 | FALSE | FALSE |
| robust_up | BP | GO:0097300 | programmed necrotic cell death | 7/1235 | 44/10880 | 0.227373968620675 | 0.999997914989212 | 0.999997914989212 | BAX/NOL3/CASP8/TRAF2/ARHGEF2/CASP6/MUTYH | 7 | FALSE | FALSE |
| robust_up | BP | GO:1904035 | regulation of epithelial cell apoptotic process | 7/1235 | 44/10880 | 0.227373968620675 | 0.999997914989212 | 0.999997914989212 | BAX/SFRP4/ESR1/MDK/HDAC3/RBX1/HAND2 | 7 | FALSE | FALSE |
| robust_up | BP | GO:0001782 | B cell homeostasis | 5/1235 | 29/10880 | 0.227463748497224 | 0.999997914989212 | 0.999997914989212 | BAX/BAK1/MEF2C/DOCK10/CD74 | 5 | FALSE | FALSE |
| robust_up | BP | GO:0045933 | positive regulation of muscle contraction | 5/1235 | 29/10880 | 0.227463748497224 | 0.999997914989212 | 0.999997914989212 | MYOCD/RGS2/NPPA/KIT/ITGA2 | 5 | TRUE | FALSE |
| robust_up | BP | GO:0048147 | negative regulation of fibroblast proliferation | 5/1235 | 29/10880 | 0.227463748497224 | 0.999997914989212 | 0.999997914989212 | BAX/FBXO4/TP53INP1/PARP10/MED31 | 5 | FALSE | FALSE |
| robust_up | BP | GO:0043524 | negative regulation of neuron apoptotic process | 17/1235 | 123/10880 | 0.228772607528472 | 0.999997914989212 | 0.999997914989212 | BAX/CCND1/BBS10/SLC25A27/NMNAT1/ADAM8/UNC5 | 17 | FALSE | FALSE |
| robust_up | BP | GO:0009142 | nucleoside triphosphate biosynthetic process | 13/1235 | 91/10880 | 0.229371848432942 | 0.999997914989212 | 0.999997914989212 | NDUFB8/CMPK2/NDUFV3/NDUFB5/MT-ND4L/DNAJC30 | 13 | FALSE | FALSE |
| robust_up | BP | GO:0031398 | positive regulation of protein ubiquitination | 13/1235 | 91/10880 | 0.229371848432942 | 0.999997914989212 | 0.999997914989212 | ARRDC3/FBXO4/RCHY1/PDCD6/HDAC3/PSMD10/CDK5R | 13 | FALSE | FALSE |
| robust_up | BP | GO:0046546 | development of primary male sexual characteristics | 13/1235 | 91/10880 | 0.229371848432942 | 0.999997914989212 | 0.999997914989212 | BAX/CCND1/AGO4/WDR48/ESR1/ACVR2A/MSH2/INHBA | 13 | FALSE | FALSE |
| robust_up | BP | GO:0006740 | NADPH regeneration | 4/1235 | 22/10880 | 0.234720155808852 | 0.999997914989212 | 0.999997914989212 | RBKS/PGLS/RPIA/RPE | 4 | FALSE | FALSE |
| robust_up | BP | GO:0007140 | male meiotic nuclear division | 4/1235 | 22/10880 | 0.234720155808852 | 0.999997914989212 | 0.999997914989212 | MYBL1/AGO4/MAEL/CYP26B1 | 4 | FALSE | FALSE |
| robust_up | BP | GO:0009083 | branched-chain amino acid catabolic process | 4/1235 | 22/10880 | 0.234720155808852 | 0.999997914989212 | 0.999997914989212 | IVD/DLD/HIBCH/ACAD8 | 4 | FALSE | FALSE |
| robust_up | BP | GO:0010039 | response to iron ion | 4/1235 | 22/10880 | 0.234720155808852 | 0.999997914989212 | 0.999997914989212 | CCND1/B2M/CCNB1/SNCA | 4 | FALSE | FALSE |
| robust_up | BP | GO:0010640 | regulation of platelet-derived growth factor receptor si | 4/1235 | 22/10880 | 0.234720155808852 | 0.999997914989212 | 0.999997914989212 | MYOCD/F3/IFT20/SNCA | 4 | FALSE | FALSE |
| robust_up | BP | GO:0032196 | transposition | 4/1235 | 22/10880 | 0.234720155808852 | 0.999997914989212 | 0.999997914989212 | SMYD5/PGBD5/SIRT7/MAEL | 4 | FALSE | FALSE |
| robust_up | BP | GO:1902751 | positive regulation of cell cycle G2/M phase transition | 4/1235 | 22/10880 | 0.234720155808852 | 0.999997914989212 | 0.999997914989212 | CCND1/CDC25A/MTA3/CCNB1 | 4 | FALSE | FALSE |
| robust_up | BP | GO:0009123 | nucleoside monophosphate metabolic process | 9/1235 | 60/10880 | 0.236625451064235 | 0.999997914989212 | 0.999997914989212 | HPRT1/DNPH1/CMPK2/TYMP/NT5M/DLG2/GUK1/DHOD | 9 | FALSE | FALSE |
| robust_up | BP | GO:0002719 | negative regulation of cytokine production involved in | 3/1235 | 15/10880 | 0.238146562057049 | 0.999997914989212 | 0.999997914989212 | NLRX1/APOA1/CUEDC2 | 3 | FALSE | FALSE |
| robust_up | BP | GO:0003085 | negative regulation of systemic arterial blood pressure | 3/1235 | 15/10880 | 0.238146562057049 | 0.999997914989212 | 0.999997914989212 | NPPA/APLN/IER3 | 3 | TRUE | FALSE |
| robust_up | BP | GO:0006577 | amino-acid betaine metabolic process | 3/1235 | 15/10880 | 0.238146562057049 | 0.999997914989212 | 0.999997914989212 | ACADM/CRAT/SLC22A4 | 3 | FALSE | FALSE |
| robust_up | BP | GO:0007608 | sensory perception of smell | 3/1235 | 15/10880 | 0.238146562057049 | 0.999997914989212 | 0.999997914989212 | TTC8/B2M/FZD2 | 3 | FALSE | FALSE |
| robust_up | BP | GO:0016540 | protein autoprocessing | 3/1235 | 15/10880 | 0.238146562057049 | 0.999997914989212 | 0.999997914989212 | CASP1/OMA1/CASP6 | 3 | FALSE | FALSE |
| robust_up | BP | GO:0021544 | subpallium development | 3/1235 | 15/10880 | 0.238146562057049 | 0.999997914989212 | 0.999997914989212 | HPRT1/BBS2/INHBA | 3 | FALSE | FALSE |
| robust_up | BP | GO:0032967 | positive regulation of collagen biosynthetic process | 3/1235 | 15/10880 | 0.238146562057049 | 0.999997914989212 | 0.999997914989212 | CBX8/INHBA/ITGA2 | 3 | FALSE | FALSE |
| robust_up | BP | GO:0036109 | alpha-linolenic acid metabolic process | 3/1235 | 15/10880 | 0.238146562057049 | 0.999997914989212 | 0.999997914989212 | EHHADH/ACAA1/SCP2 | 3 | FALSE | FALSE |
| robust_up | BP | GO:0051152 | positive regulation of smooth muscle cell differentiation | 3/1235 | 15/10880 | 0.238146562057049 | 0.999997914989212 | 0.999997914989212 | MYOCD/EFEMP2/KIT | 3 | FALSE | FALSE |
| robust_up | BP | GO:0060219 | camera-type eye photoreceptor cell differentiation | 3/1235 | 15/10880 | 0.238146562057049 | 0.999997914989212 | 0.999997914989212 | BBS10/THY1/TTC8 | 3 | FALSE | FALSE |
| robust_up | BP | GO:0070131 | positive regulation of mitochondrial translation | 3/1235 | 15/10880 | 0.238146562057049 | 0.999997914989212 | 0.999997914989212 | UQCC2/COA3/C1QBP | 3 | FALSE | FALSE |
| robust_up | BP | GO:0071800 | podosome assembly | 3/1235 | 15/10880 | 0.238146562057049 | 0.999997914989212 | 0.999997914989212 | BIN2/FSCN1/KIF9 | 3 | FALSE | FALSE |
| robust_up | BP | GO:0097091 | synaptic vesicle clustering | 3/1235 | 15/10880 | 0.238146562057049 | 0.999997914989212 | 0.999997914989212 | BRSK1/BSN/PCDH17 | 3 | FALSE | FALSE |
| robust_up | BP | GO:0098915 | membrane repolarization during ventricular cardiac mus | 3/1235 | 15/10880 | 0.238146562057049 | 0.999997914989212 | 0.999997914989212 | SCN2B/NOS1/KCNJ3 | 3 | FALSE | FALSE |
| robust_up | BP | GO:1903894 | regulation of IRE1-mediated unfolded protein response | 3/1235 | 15/10880 | 0.238146562057049 | 0.999997914989212 | 0.999997914989212 | BAX/BAK1/BBC3 | 3 | FALSE | FALSE |
| robust_up | BP | GO:2000369 | regulation of clathrin-dependent endocytosis | 3/1235 | 15/10880 | 0.238146562057049 | 0.999997914989212 | 0.999997914989212 | UNC119/TNK2/UBQLN2 | 3 | FALSE | FALSE |
| robust_up | BP | GO:0030888 | regulation of B cell proliferation | 6/1235 | 37/10880 | 0.238250591361544 | 0.999997914989212 | 0.999997914989212 | TNFRSF4/INPP5D/PTPRC/MEF2C/CD74/TCF3 | 6 | FALSE | FALSE |
| robust_up | BP | GO:0046488 | phosphatidylinositol metabolic process | 17/1235 | 124/10880 | 0.23907811775468 | 0.999997914989212 | 0.999997914989212 | DPM1/BPNT1/EFR3A/DGKE/INPP5D/PIP5K1A/PGAP3/PL | 17 | FALSE | FALSE |
| robust_up | BP | GO:0045639 | positive regulation of myeloid cell differentiation | 11/1235 | 76/10880 | 0.240459317526037 | 0.999997914989212 | 0.999997914989212 | MTURN/IL34/ISG15/INPP5D/ANKRD54/ACVR2A/PRMT1 | 11 | FALSE | FALSE |
| robust_up | BP | GO:0051091 | positive regulation of DNA-binding transcription factor a | 11/1235 | 76/10880 | 0.240459317526037 | 0.999997914989212 | 0.999997914989212 | ESR1/CLU/PRDX3/CAMK2A/TRAF2/CIB1/ARHGEF2/KIT/ | 11 | FALSE | FALSE |
| robust_up | BP | GO:0009201 | ribonucleoside triphosphate biosynthetic process | 12/1235 | 84/10880 | 0.241212349549621 | 0.999997914989212 | 0.999997914989212 | NDUFB8/NDUFV3/NDUFB5/MT-ND4L/DNAJC30/NDUFB | 12 | FALSE | FALSE |
| robust_up | BP | GO:0008630 | intrinsic apoptotic signaling pathway in response to DN | 13/1235 | 92/10880 | 0.241439471843986 | 0.999997914989212 | 0.999997914989212 | BAX/RPS27L/CLU/IER3/MSH2/RAD9A/MAEL/BAK1/BBC3 | 13 | FALSE | FALSE |
| robust_up | BP | GO:0001819 | positive regulation of cytokine production | 39/1235 | 306/10880 | 0.241939977689748 | 0.999997914989212 | 0.999997914989212 | SCAMP5/HSPB1/SORL1/SPN/ISG15/ADAM8/OAS3/IL1RA | 39 | FALSE | FALSE |
| robust_up | BP | GO:0006220 | pyrimidine nucleotide metabolic process | 7/1235 | 45/10880 | 0.244996881698316 | 0.999997914989212 | 0.999997914989212 | UNG/CMPK2/TYMP/NT5M/DHODH/DCTPP1/NME5 | 7 | FALSE | FALSE |
| robust_up | BP | GO:0042698 | ovulation cycle | 7/1235 | 45/10880 | 0.244996881698316 | 0.999997914989212 | 0.999997914989212 | GAS2/ESR1/MDK/GNRH1/PTN/INHBA/SLC26A6 | 7 | FALSE | FALSE |
| robust_up | BP | GO:0043094 | metabolic compound salvage | 7/1235 | 45/10880 | 0.244996881698316 | 0.999997914989212 | 0.999997914989212 | HPRT1/DNPH1/NMNAT1/PARP9/MTAP/PARP10/NAXD | 7 | FALSE | FALSE |
| robust_up | BP | GO:0006721 | terpenoid metabolic process | 8/1235 | 53/10880 | 0.249251990610908 | 0.999997914989212 | 0.999997914989212 | DPM1/PNPLA4/ADH5/PECR/CYP26B1/DPM3/SRD5A1/CY | 8 | FALSE | FALSE |
| robust_up | BP | GO:0001912 | positive regulation of leukocyte mediated cytotoxicity | 5/1235 | 30/10880 | 0.249495268905046 | 0.999997914989212 | 0.999997914989212 | PTPRC/B2M/POMC/HLA-B/KLRD1 | 5 | FALSE | FALSE |
| robust_up | BP | GO:0002691 | regulation of cellular extravasation | 5/1235 | 30/10880 | 0.249495268905046 | 0.999997914989212 | 0.999997914989212 | JAM3/THY1/ADAM8/ITGA4/MDK | 5 | FALSE | FALSE |

| set | ONTOLOGY | ID | Description | GeneRatio | BgRatio | pvalue | p.adjust | qvalue | geneID | Count | contains_NPPA | contains_NPPB |
|---|---|---|---|---|---|---|---|---|---|---|---|---|
| robust_up | BP | GO:0002792 | negative regulation of peptide secretion | 5/1235 | 30/10880 | 0.249495268905046 | 0.999997914989212 | 0.999997914989212 | VSNL1/PFKL/SIRT4/PSMD9/CD74 | 5 | FALSE | FALSE |
| robust_up | BP | GO:0006301 | postreplication repair | 5/1235 | 30/10880 | 0.249495268905046 | 0.999997914989212 | 0.999997914989212 | POLI/RCHY1/MSH2/PRIMPOL/PARP10 | 5 | FALSE | FALSE |
| robust_up | BP | GO:0007095 | mitotic G2 DNA damage checkpoint signaling | 5/1235 | 30/10880 | 0.249495268905046 | 0.999997914989212 | 0.999997914989212 | BRSK1/IER3/SYF2/CDK5RAP3/BABAM1 | 5 | FALSE | FALSE |
| robust_up | BP | GO:0043173 | nucleotide salvage | 5/1235 | 30/10880 | 0.249495268905046 | 0.999997914989212 | 0.999997914989212 | HPRT1/NMNAT1/PARP9/PARP10/NAXD | 5 | FALSE | FALSE |
| robust_up | BP | GO:0045069 | regulation of viral genome replication | 9/1235 | 61/10880 | 0.251867492012214 | 0.999997914989212 | 0.999997914989212 | PPIE/ISG15/OAS3/OAS1/OAS2/IFIT1/MX1/IFIH1/RSAD2 | 9 | FALSE | FALSE |
| robust_up | BP | GO:0070588 | calcium ion transmembrane transport | 25/1235 | 191/10880 | 0.252901625908965 | 0.999997914989212 | 0.999997914989212 | BAX/NPPA/THY1/ORAI3/CXCL9/SUMO1/NOS1/TRPV3/P | 25 | TRUE | FALSE |
| robust_up | BP | GO:0015695 | organic cation transport | 10/1235 | 69/10880 | 0.253351739436903 | 0.999997914989212 | 0.999997914989212 | RGS2/SLC16A9/SLC44A3/RGS4/SLC43A2/SLC44A2/SLC22 | 10 | FALSE | FALSE |
| robust_up | BP | GO:0097696 | cell surface receptor signaling pathway via STAT | 13/1235 | 93/10880 | 0.25374524848308 | 0.999997914989212 | 0.999997914989212 | CTF1/STAT4/OCIAD1/PARP14/PTPRC/WDR48/PARP9/ST | 13 | FALSE | FALSE |
| robust_up | BP | GO:0002821 | positive regulation of adaptive immune response | 11/1235 | 77/10880 | 0.254027377894797 | 0.999997914989212 | 0.999997914989212 | PTPRC/B2M/AKIRIN2/KMT5C/MSH2/PMS2/RSAD2/TRAF | 11 | FALSE | FALSE |
| robust_up | BP | GO:1901874 | negative regulation of post-translational protein modific | 11/1235 | 77/10880 | 0.254027377894797 | 0.999997914989212 | 0.999997914989212 | HMG20A/BEX4/BEX1/ISG15/MAD2L1/SIRT7/IVNS1ABP/ | 11 | FALSE | FALSE |
| robust_up | BP | GO:0042073 | intraciliary transport | 6/1235 | 38/10880 | 0.258002629719805 | 0.999997914989212 | 0.999997914989212 | DYNLL1/IFT22/DYNC2LI1/IFT43/IFT20/IFT80 | 6 | FALSE | FALSE |
| robust_up | BP | GO:0001504 | neurotransmitter uptake | 4/1235 | 23/10880 | 0.260647357347348 | 0.999997914989212 | 0.999997914989212 | GFAP/SLC6A13/NOS1/SNCA | 4 | FALSE | FALSE |
| robust_up | BP | GO:0006308 | DNA catabolic process | 4/1235 | 23/10880 | 0.260647357347348 | 0.999997914989212 | 0.999997914989212 | BAX/NMNAT1/SETMAR/NME5 | 4 | FALSE | FALSE |
| robust_up | BP | GO:0006699 | bile acid biosynthetic process | 4/1235 | 23/10880 | 0.260647357347348 | 0.999997914989212 | 0.999997914989212 | OSBPL7/HSD3B7/ACOX2/SCP2 | 4 | FALSE | FALSE |
| robust_up | BP | GO:0006921 | cellular component disassembly involved in execution ph | 4/1235 | 23/10880 | 0.260647357347348 | 0.999997914989212 | 0.999997914989212 | BAX/NMNAT1/BLCAP/CDK5RAP3 | 4 | FALSE | FALSE |
| robust_up | BP | GO:0033198 | response to ATP | 4/1235 | 23/10880 | 0.260647357347348 | 0.999997914989212 | 0.999997914989212 | P2RX6/CIB2/SOD1/NT5E | 4 | FALSE | FALSE |
| robust_up | BP | GO:0043267 | negative regulation of potassium ion transport | 4/1235 | 23/10880 | 0.260647357347348 | 0.999997914989212 | 0.999997914989212 | SUMO1/NOS1/RGS4/BIN1 | 4 | FALSE | FALSE |
| robust_up | BP | GO:0046427 | positive regulation of receptor signaling pathway via JA | 4/1235 | 23/10880 | 0.260647357347348 | 0.999997914989212 | 0.999997914989212 | OCIAD1/WDR48/CAMK2A/KIT | 4 | FALSE | FALSE |
| robust_up | BP | GO:0046621 | negative regulation of organ growth | 4/1235 | 23/10880 | 0.260647357347348 | 0.999997914989212 | 0.999997914989212 | RGS2/RGS4/PAK1/TBX5 | 4 | FALSE | FALSE |
| robust_up | BP | GO:0051156 | glucose 6-phosphate metabolic process | 4/1235 | 23/10880 | 0.260647357347348 | 0.999997914989212 | 0.999997914989212 | RBKS/PGLS/RPIA/RPE | 4 | FALSE | FALSE |
| robust_up | BP | GO:0060333 | type II interferon-mediated signaling pathway | 4/1235 | 23/10880 | 0.260647357347348 | 0.999997914989212 | 0.999997914989212 | NLRC5/PARP14/PARP9/IFNGR2 | 4 | FALSE | FALSE |
| robust_up | BP | GO:0060544 | regulation of necroptotic process | 4/1235 | 23/10880 | 0.260647357347348 | 0.999997914989212 | 0.999997914989212 | CASP8/ARHGEF2/CASP6/MUTYH | 4 | FALSE | FALSE |
| robust_up | BP | GO:1905562 | regulation of vascular endothelial cell proliferation | 4/1235 | 23/10880 | 0.260647357347348 | 0.999997914989212 | 0.999997914989212 | ITGA4/APLN/MDK/MEF2C | 4 | FALSE | FALSE |
| robust_up | BP | GO:0007098 | centrosome cycle | 16/1235 | 118/10880 | 0.261971120761113 | 0.999997914989212 | 0.999997914989212 | BRSK1/TUBE1/ITGB1BP2/KIAA0753/CETN2/GADD45A/R | 16 | FALSE | FALSE |
| robust_up | BP | GO:0001961 | positive regulation of cytokine-mediated signaling path | 7/1235 | 46/10880 | 0.263026414828509 | 0.999997914989212 | 0.999997914989212 | NLRC5/PARP14/PARP9/IRF7/CASP1/TRAF2/CD74 | 7 | FALSE | FALSE |
| robust_up | BP | GO:0040014 | regulation of multicellular organism growth | 7/1235 | 46/10880 | 0.263026414828509 | 0.999997914989212 | 0.999997914989212 | BBS2/CACNA2D2/SOD1/HDAC3/FOXS1/GPAM/LGMN | 7 | FALSE | FALSE |
| robust_up | BP | GO:0060997 | dendritic spine morphogenesis | 7/1235 | 46/10880 | 0.263026414828509 | 0.999997914989212 | 0.999997914989212 | CAMK2B/MAPRE3/SLC30A1/KIF1A/SRCIN1/ARHGAP33/ | 7 | FALSE | FALSE |
| robust_up | BP | GO:0001889 | liver development | 15/1235 | 110/10880 | 0.263579933840103 | 0.999997914989212 | 0.999997914989212 | CCND1/PPDPF/HPN/ACADM/RHBDD3/CCDC40/HNRNPD | 15 | FALSE | FALSE |
| robust_up | BP | GO:0002706 | regulation of lymphocyte mediated immunity | 14/1235 | 102/10880 | 0.26503020971308 | 0.999997914989212 | 0.999997914989212 | SPN/PARP3/INPP5D/PTPRC/B2M/KMT5C/MSH2/PMS2/[illegible] | 14 | FALSE | FALSE |
| robust_up | BP | GO:0071466 | cellular response to xenobiotic stimulus | 14/1235 | 102/10880 | 0.26503020971308 | 0.999997914989212 | 0.999997914989212 | CYB5B/NOS1/RECQL5/FMO4/GUK1/UCHL1/ACAA1/CYP2 | 14 | FALSE | FALSE |
| robust_up | BP | GO:0006469 | negative regulation of protein kinase activity | 9/1235 | 62/10880 | 0.267422291356574 | 0.999997914989212 | 0.999997914989212 | NPPA/THY1/PKIA/PTPRC/SRCIN1/GADD45A/CDK5RAP3/ | 9 | TRUE | FALSE |
| robust_up | BP | GO:0071479 | cellular response to ionizing radiation | 9/1235 | 62/10880 | 0.267422291356574 | 0.999997914989212 | 0.999997914989212 | SWI5/FBXO4/RHNO1/CCND2/GADD45A/RAD9A/BBC3/G | 9 | FALSE | FALSE |
| robust_up | BP | GO:0000245 | spliceosomal complex assembly | 10/1235 | 70/10880 | 0.267974379165656 | 0.999997914989212 | 0.999997914989212 | SCAF11/SNRPB2/SF3B6/DDX39B/SRPK3/NOL3/ZRSR2/S | 10 | FALSE | FALSE |
| robust_up | BP | GO:0003096 | renal sodium ion transport | 3/1235 | 16/10880 | 0.270229916874636 | 0.999997914989212 | 0.999997914989212 | MAGED2/RBX1/CLCNKB | 3 | FALSE | FALSE |
| robust_up | BP | GO:0006103 | 2-oxoglutarate metabolic process | 3/1235 | 16/10880 | 0.270229916874636 | 0.999997914989212 | 0.999997914989212 | DLD/ADHFE1/PHYH | 3 | FALSE | FALSE |
| robust_up | BP | GO:0006700 | C21-steroid hormone biosynthetic process | 3/1235 | 16/10880 | 0.270229916874636 | 0.999997914989212 | 0.999997914989212 | CLCN2/CYP11A1/SCP2 | 3 | FALSE | FALSE |
| robust_up | BP | GO:0007398 | ectoderm development | 3/1235 | 16/10880 | 0.270229916874636 | 0.999997914989212 | 0.999997914989212 | EDA2R/VPS52/FZD7 | 3 | FALSE | FALSE |
| robust_up | BP | GO:0008090 | retrograde axonal transport | 3/1235 | 16/10880 | 0.270229916874636 | 0.999997914989212 | 0.999997914989212 | DLG2/KIF1A/SOD1 | 3 | FALSE | FALSE |
| robust_up | BP | GO:0008211 | glucocorticoid metabolic process | 3/1235 | 16/10880 | 0.270229916874636 | 0.999997914989212 | 0.999997914989212 | APOA1/CYP11A1/NR3C1 | 3 | FALSE | FALSE |
| robust_up | BP | GO:0009072 | aromatic amino acid metabolic process | 3/1235 | 16/10880 | 0.270229916874636 | 0.999997914989212 | 0.999997914989212 | QDPR/QPRT/FAH | 3 | FALSE | FALSE |
| robust_up | BP | GO:0010714 | positive regulation of collagen metabolic process | 3/1235 | 16/10880 | 0.270229916874636 | 0.999997914989212 | 0.999997914989212 | CBX8/INHBA/ITGA2 | 3 | FALSE | FALSE |
| robust_up | BP | GO:0016973 | poly(A)+ mRNA export from nucleus | 3/1235 | 16/10880 | 0.270229916874636 | 0.999997914989212 | 0.999997914989212 | PABPN1/GLE1/DDX19A | 3 | FALSE | FALSE |
| robust_up | BP | GO:0032891 | negative regulation of organic acid transport | 3/1235 | 16/10880 | 0.270229916874636 | 0.999997914989212 | 0.999997914989212 | RGS2/RGS4/SLC43A2 | 3 | FALSE | FALSE |
| robust_up | BP | GO:0042407 | cristae formation | 3/1235 | 16/10880 | 0.270229916874636 | 0.999997914989212 | 0.999997914989212 | APOO/CHCHD6/OMA1 | 3 | FALSE | FALSE |
| robust_up | BP | GO:0042832 | defense response to protozoan | 3/1235 | 16/10880 | 0.270229916874636 | 0.999997914989212 | 0.999997914989212 | GBP1/TSPAN32/CCDC88B | 3 | FALSE | FALSE |
| robust_up | BP | GO:0043407 | negative regulation of MAP kinase activity | 3/1235 | 16/10880 | 0.270229916874636 | 0.999997914989212 | 0.999997914989212 | NPPA/CDK5RAP3/STK38 | 3 | TRUE | FALSE |
| robust_up | BP | GO:0060252 | positive regulation of glial cell proliferation | 3/1235 | 16/10880 | 0.270229916874636 | 0.999997914989212 | 0.999997914989212 | GFAP/ATXN1/VEGFC | 3 | FALSE | FALSE |
| robust_up | BP | GO:0060382 | regulation of DNA strand elongation | 3/1235 | 16/10880 | 0.270229916874636 | 0.999997914989212 | 0.999997914989212 | RUVBL1/TFPT/INO80C | 3 | FALSE | FALSE |
| robust_up | BP | GO:0061003 | positive regulation of dendritic spine morphogenesis | 3/1235 | 16/10880 | 0.270229916874636 | 0.999997914989212 | 0.999997914989212 | CAMK2B/MAPRE3/SLC30A1 | 3 | FALSE | FALSE |
| robust_up | BP | GO:0061684 | chaperone-mediated autophagy | 3/1235 | 16/10880 | 0.270229916874636 | 0.999997914989212 | 0.999997914989212 | GFAP/CLU/SNCA | 3 | FALSE | FALSE |
| robust_up | BP | GO:0070294 | renal sodium ion absorption | 3/1235 | 16/10880 | 0.270229916874636 | 0.999997914989212 | 0.999997914989212 | MAGED2/RBX1/CLCNKB | 3 | FALSE | FALSE |
| robust_up | BP | GO:0070886 | positive regulation of calcineurin-NFAT signaling cascade | 3/1235 | 16/10880 | 0.270229916874636 | 0.999997914989212 | 0.999997914989212 | CAMTA1/CIB1/CHERP | 3 | FALSE | FALSE |
| robust_up | BP | GO:0072567 | chemokine (C-X-C motif) ligand 2 production | 3/1235 | 16/10880 | 0.270229916874636 | 0.999997914989212 | 0.999997914989212 | OAS3/OAS1/CD74 | 3 | FALSE | FALSE |
| robust_up | BP | GO:0098810 | neurotransmitter reuptake | 3/1235 | 16/10880 | 0.270229916874636 | 0.999997914989212 | 0.999997914989212 | SLC6A13/NOS1/SNCA | 3 | FALSE | FALSE |
| robust_up | BP | GO:0106058 | positive regulation of calcineurin-mediated signaling | 3/1235 | 16/10880 | 0.270229916874636 | 0.999997914989212 | 0.999997914989212 | CAMTA1/CIB1/CHERP | 3 | FALSE | FALSE |
| robust_up | BP | GO:1905564 | positive regulation of vascular endothelial cell proliferat | 3/1235 | 16/10880 | 0.270229916874636 | 0.999997914989212 | 0.999997914989212 | ITGA4/APLN/MDK | 3 | FALSE | FALSE |
| robust_up | BP | GO:2000341 | regulation of chemokine (C-X-C motif) ligand 2 producti | 3/1235 | 16/10880 | 0.270229916874636 | 0.999997914989212 | 0.999997914989212 | OAS3/OAS1/CD74 | 3 | FALSE | FALSE |
| robust_up | BP | GO:0009260 | ribonucleotide biosynthetic process | 17/1235 | 127/10880 | 0.271077953883587 | 0.999997914989212 | 0.999997914989212 | NPPA/HPRT1/NDUFB8/NDUFV3/NDUFB5/GUK1/MT-ND | 17 | TRUE | FALSE |
| robust_up | BP | GO:0000154 | rRNA modification | 5/1235 | 31/10880 | 0.272034428031942 | 0.999997914989212 | 0.999997914989212 | ZCCHC4/TFB1M/SPOUT1/MRM2/GAR1 | 5 | FALSE | FALSE |
| robust_up | BP | GO:0001895 | retina homeostasis | 5/1235 | 31/10880 | 0.272034428031942 | 0.999997914989212 | 0.999997914989212 | BBS10/BBS2/CIB2/SOD1/NPHP3 | 5 | FALSE | FALSE |
| robust_up | BP | GO:0002478 | antigen processing and presentation of exogenous pepti | 5/1235 | 31/10880 | 0.272034428031942 | 0.999997914989212 | 0.999997914989212 | B2M/HLA-DMB/LGMN/CD74/HLA-DOA | 5 | FALSE | FALSE |
| robust_up | BP | GO:0007520 | myoblast fusion | 5/1235 | 31/10880 | 0.272034428031942 | 0.999997914989212 | 0.999997914989212 | PTGFRN/CXCL9/DYRK1B/NOS1/TMEM182 | 5 | FALSE | FALSE |

| set | ONTOLOGY | ID | Description | GeneRatio | BgRatio | pvalue | p.adjust | qvalue | geneID | Count | contains_NPPA | contains_NPPB |
|---|---|---|---|---|---|---|---|---|---|---|---|---|
| robust_up | BP | GO:0031343 | positive regulation of cell killing | 5/1235 | 31/10880 | 0.272034428031942 | 0.999997914989212 | 0.999997914989212 | PTPRC/B2M/POMC/HLA-B/KLRD1 | 5 | FALSE | FALSE |
| robust_up | BP | GO:0046823 | negative regulation of nucleocytoplasmic transport | 5/1235 | 31/10880 | 0.272034428031942 | 0.999997914989212 | 0.999997914989212 | MDFIC/PKIA/SUMO1/RBM10/HDAC3 | 5 | FALSE | FALSE |
| robust_up | BP | GO:0099054 | presynapse assembly | 5/1235 | 31/10880 | 0.272034428031942 | 0.999997914989212 | 0.999997914989212 | IL1RAP/FZD1/BSN/PCDH17/SNCA | 5 | FALSE | FALSE |
| robust_up | BP | GO:1902003 | regulation of amyloid-beta formation | 5/1235 | 31/10880 | 0.272034428031942 | 0.999997914989212 | 0.999997914989212 | SORL1/CLU/GGA3/PIN1/BIN1 | 5 | FALSE | FALSE |
| robust_up | BP | GO:0006694 | steroid biosynthetic process | 15/1235 | 111/10880 | 0.275269364327446 | 0.999997914989212 | 0.999997914989212 | HSD17B12/APOA1/CLCN2/CYP11A1/FGF1/HSD17B8/CY | 15 | FALSE | FALSE |
| robust_up | BP | GO:0099536 | synaptic signaling | 58/1235 | 472/10880 | 0.276441466840476 | 0.999997914989212 | 0.999997914989212 | SCN2B/NCDN/CADPS/FRRS1L/UNC119/EXT1/CAMK2B/N | 58 | TRUE | FALSE |
| robust_up | BP | GO:0032479 | regulation of type I interferon production | 14/1235 | 103/10880 | 0.277213559728129 | 0.999997914989212 | 0.999997914989212 | NLRX1/ISG15/OAS3/XAF1/OAS1/OAS2/GAPDH/ZCCHC3/ | 14 | FALSE | FALSE |
| robust_up | BP | GO:0032606 | type I interferon production | 14/1235 | 103/10880 | 0.277213559728129 | 0.999997914989212 | 0.999997914989212 | NLRX1/ISG15/OAS3/XAF1/OAS1/OAS2/GAPDH/ZCCHC3/ | 14 | FALSE | FALSE |
| robust_up | BP | GO:0042326 | negative regulation of phosphorylation | 14/1235 | 103/10880 | 0.277213559728129 | 0.999997914989212 | 0.999997914989212 | NPPA/THY1/DYNLL1/PKIA/PARP14/PTPRC/SRCIN1/GAD | 14 | TRUE | FALSE |
| robust_up | BP | GO:0006739 | NADP+ metabolic process | 6/1235 | 39/10880 | 0.278169156917746 | 0.999997914989212 | 0.999997914989212 | NADK2/RBKS/TP53I3/PGLS/RPIA/RPE | 6 | FALSE | FALSE |
| robust_up | BP | GO:0034113 | heterotypic cell-cell adhesion | 6/1235 | 39/10880 | 0.278169156917746 | 0.999997914989212 | 0.999997914989212 | JAM3/APOA1/THY1/ITGA4/PTPRC/ITGAX | 6 | FALSE | FALSE |
| robust_up | BP | GO:0034205 | amyloid-beta formation | 6/1235 | 39/10880 | 0.278169156917746 | 0.999997914989212 | 0.999997914989212 | SORL1/APOA1/CLU/GGA3/PIN1/BIN1 | 6 | FALSE | FALSE |
| robust_up | BP | GO:0035088 | establishment or maintenance of apical/basal cell polari | 6/1235 | 39/10880 | 0.278169156917746 | 0.999997914989212 | 0.999997914989212 | TTC8/DLG2/PARD6G/FSCN1/IFT20/PATJ | 6 | FALSE | FALSE |
| robust_up | BP | GO:0046888 | negative regulation of hormone secretion | 6/1235 | 39/10880 | 0.278169156917746 | 0.999997914989212 | 0.999997914989212 | VSNL1/PFKL/SIRT4/CRY2/INHBA/PSMD9 | 6 | FALSE | FALSE |
| robust_up | BP | GO:0048168 | regulation of neuronal synaptic plasticity | 6/1235 | 39/10880 | 0.278169156917746 | 0.999997914989212 | 0.999997914989212 | NCDN/CAMK2B/CAMK2A/KIT/PPFIA3/SNCA | 6 | FALSE | FALSE |
| robust_up | BP | GO:0060071 | Wnt signaling pathway, planar cell polarity pathway | 6/1235 | 39/10880 | 0.278169156917746 | 0.999997914989212 | 0.999997914989212 | DACT1/MKS1/FZD2/FZD7/CTHRC1/NPHP3 | 6 | FALSE | FALSE |
| robust_up | BP | GO:0061245 | establishment or maintenance of bipolar cell polarity | 6/1235 | 39/10880 | 0.278169156917746 | 0.999997914989212 | 0.999997914989212 | TTC8/DLG2/PARD6G/FSCN1/IFT20/PATJ | 6 | FALSE | FALSE |
| robust_up | BP | GO:1901657 | glycosyl compound metabolic process | 8/1235 | 55/10880 | 0.282899169192379 | 0.999997914989212 | 0.999997914989212 | HPRT1/DNPH1/TYMP/ADA2/NT5E/MTAP/NME5/CBR4 | 8 | FALSE | FALSE |
| robust_up | BP | GO:0010657 | muscle cell apoptotic process | 9/1235 | 63/10880 | 0.28325752719343 | 0.999997914989212 | 0.999997914989212 | MYOCD/ESR1/MDK/RBM10/SIRT4/CAMK2A/NOL3/HAN | 9 | FALSE | FALSE |
| robust_up | BP | GO:0051298 | centrosome duplication | 9/1235 | 63/10880 | 0.28325752719343 | 0.999997914989212 | 0.999997914989212 | BRSK1/ITGB1BP2/KIAA0753/CETN2/RTTN/CEP192/PLK2 | 9 | FALSE | FALSE |
| robust_up | BP | GO:0051881 | regulation of mitochondrial membrane potential | 9/1235 | 63/10880 | 0.28325752719343 | 0.999997914989212 | 0.999997914989212 | TSPAN9/BAX/SLC25A27/IFI6/SOD1/PRDX3/NDUFC2/BA | 9 | FALSE | FALSE |
| robust_up | BP | GO:0098869 | cellular oxidant detoxification | 9/1235 | 63/10880 | 0.28325752719343 | 0.999997914989212 | 0.999997914989212 | PXDNL/IPCEF1/SOD1/SESN2/PRDX3/SOD3/MGST3/TP53 | 9 | FALSE | FALSE |
| robust_up | BP | GO:0030218 | erythrocyte differentiation | 16/1235 | 120/10880 | 0.28462205642321 | 0.999997914989212 | 0.999997914989212 | FECH/TMEM14C/ISG15/INPP5D/ANKRD54/IKZF1/LYAR | 16 | FALSE | FALSE |
| robust_up | BP | GO:0001914 | regulation of T cell mediated cytotoxicity | 4/1235 | 24/10880 | 0.28708297752889 | 0.999997914989212 | 0.999997914989212 | PTPRC/B2M/HLA-B/KLRD1 | 4 | FALSE | FALSE |
| robust_up | BP | GO:0007218 | neuropeptide signaling pathway | 4/1235 | 24/10880 | 0.28708297752889 | 0.999997914989212 | 0.999997914989212 | SORL1/NPPA/POMC/PENK | 4 | TRUE | FALSE |
| robust_up | BP | GO:0008207 | C21-steroid hormone metabolic process | 4/1235 | 24/10880 | 0.28708297752889 | 0.999997914989212 | 0.999997914989212 | CLCN2/CYP11A1/SCP2/SRD5A1 | 4 | FALSE | FALSE |
| robust_up | BP | GO:0044060 | regulation of endocrine process | 4/1235 | 24/10880 | 0.28708297752889 | 0.999997914989212 | 0.999997914989212 | APLN/POMC/CRY2/INHBA | 4 | FALSE | FALSE |
| robust_up | BP | GO:0045745 | positive regulation of G protein-coupled receptor signal | 4/1235 | 24/10880 | 0.28708297752889 | 0.999997914989212 | 0.999997914989212 | RGS2/NOS1/POMC/GPR27 | 4 | FALSE | FALSE |
| robust_up | BP | GO:0070633 | transepithelial transport | 4/1235 | 24/10880 | 0.28708297752889 | 0.999997914989212 | 0.999997914989212 | ABCG2/SLC26A6/CLCNKB/PARP12 | 4 | FALSE | FALSE |
| robust_up | BP | GO:0071549 | cellular response to dexamethasone stimulus | 4/1235 | 24/10880 | 0.28708297752889 | 0.999997914989212 | 0.999997914989212 | FECH/NR3C1/CASP9/SRD5A1 | 4 | FALSE | FALSE |
| robust_up | BP | GO:0090022 | regulation of neutrophil chemotaxis | 4/1235 | 24/10880 | 0.28708297752889 | 0.999997914989212 | 0.999997914989212 | JAM3/C1QBP/MDK/CD74 | 4 | FALSE | FALSE |
| robust_up | BP | GO:0098868 | bone growth | 4/1235 | 24/10880 | 0.28708297752889 | 0.999997914989212 | 0.999997914989212 | EXT1/FGFR3/IFT80/COL27A1 | 4 | FALSE | FALSE |
| robust_up | BP | GO:0101023 | vascular endothelial cell proliferation | 4/1235 | 24/10880 | 0.28708297752889 | 0.999997914989212 | 0.999997914989212 | ITGA4/APLN/MDK/MEF2C | 4 | FALSE | FALSE |
| robust_up | BP | GO:1904752 | regulation of vascular associated smooth muscle cell mig | 4/1235 | 24/10880 | 0.28708297752889 | 0.999997914989212 | 0.999997914989212 | MYOCD/PAK1/MEF2C/DOCK7 | 4 | FALSE | FALSE |
| robust_up | BP | GO:0045930 | negative regulation of mitotic cell cycle | 22/1235 | 170/10880 | 0.288293121419588 | 0.999997914989212 | 0.999997914989212 | CCND1/BRSK1/TOM1L2/RPS27L/PRMT2/DACT1/MAD2L | 22 | FALSE | FALSE |
| robust_up | BP | GO:0071900 | regulation of protein serine/threonine kinase activity | 12/1235 | 88/10880 | 0.294156232751451 | 0.999997914989212 | 0.999997914989212 | NPPA/PKIA/CDC25A/GADD45A/FGF1/PSMD10/CDK5RAP | 12 | TRUE | FALSE |
| robust_up | BP | GO:1903900 | regulation of viral life cycle | 12/1235 | 88/10880 | 0.294156232751451 | 0.999997914989212 | 0.999997914989212 | PPIE/ISG15/OAS3/OAS1/OAS2/IFIT1/MX1/IFIH1/RSAD2/ | 12 | FALSE | FALSE |
| robust_up | BP | GO:0031400 | negative regulation of protein modification process | 23/1235 | 179/10880 | 0.294672197475079 | 0.999997914989212 | 0.999997914989212 | HMG20A/BEX4/NPPA/THY1/BEX1/ISG15/PKIA/PARP14/ | 23 | TRUE | FALSE |
| robust_up | BP | GO:0001913 | T cell mediated cytotoxicity | 5/1235 | 32/10880 | 0.294978783104401 | 0.999997914989212 | 0.999997914989212 | HPRT1/PTPRC/B2M/HLA-B/KLRD1 | 5 | FALSE | FALSE |
| robust_up | BP | GO:0030501 | positive regulation of bone mineralization | 5/1235 | 32/10880 | 0.294978783104401 | 0.999997914989212 | 0.999997914989212 | ISG15/ATRAID/ACVR2A/PTN/MEF2C | 5 | FALSE | FALSE |
| robust_up | BP | GO:1902622 | regulation of neutrophil migration | 5/1235 | 32/10880 | 0.294978783104401 | 0.999997914989212 | 0.999997914989212 | JAM3/ADAM8/C1QBP/MDK/CD74 | 5 | FALSE | FALSE |
| robust_up | BP | GO:0002250 | adaptive immune response | 33/1235 | 263/10880 | 0.295202407591803 | 0.999997914989212 | 0.999997914989212 | JAM3/UNG/HPRT1/SPN/STAT4/KLHL6/PARP3/PRDM1/IN | 33 | FALSE | FALSE |
| robust_up | BP | GO:0009416 | response to light stimulus | 28/1235 | 221/10880 | 0.295825624367061 | 0.999997914989212 | 0.999997914989212 | BAX/UNC119/EXT1/CCND1/BBS10/PLEKHB1/BRSK1/FE | 28 | FALSE | FALSE |
| robust_up | BP | GO:0046496 | nicotinamide nucleotide metabolic process | 19/1235 | 146/10880 | 0.297861701498559 | 0.999997914989212 | 0.999997914989212 | NMNAT1/XPO4/PFKL/SLC25A11/GAPDH/PARP9/NADK2/ | 19 | FALSE | FALSE |
| robust_up | BP | GO:0120031 | plasma membrane bounded cell projection assembly | 51/1235 | 416/10880 | 0.297886336756798 | 0.999997914989212 | 0.999997914989212 | NEK1/BBS10/TTLL1/BBS2/FAM149B1/TTC8/DYNLL1/VD | 51 | FALSE | FALSE |
| robust_up | BP | GO:0001738 | morphogenesis of a polarized epithelium | 6/1235 | 40/10880 | 0.298678947412538 | 0.999997914989212 | 0.999997914989212 | BRSK1/TTC8/NPHP1/ASTN2/IFT20/CTHRC1 | 6 | FALSE | FALSE |
| robust_up | BP | GO:0002437 | inflammatory response to antigenic stimulus | 6/1235 | 40/10880 | 0.298678947412538 | 0.999997914989212 | 0.999997914989212 | EXT1/SPN/PNMA1/PSMB4/PLK2/HMGB2 | 6 | FALSE | FALSE |
| robust_up | BP | GO:0019320 | hexose catabolic process | 6/1235 | 40/10880 | 0.298678947412538 | 0.999997914989212 | 0.999997914989212 | PFKL/MPI/GLB1L/HSD17B14/TKFC/GALE | 6 | FALSE | FALSE |
| robust_up | BP | GO:0047496 | vesicle transport along microtubule | 6/1235 | 40/10880 | 0.298678947412538 | 0.999997914989212 | 0.999997914989212 | KIF13A/AP3M2/BLOC1S5/KIF1A/BLOC1S4/TRAK1 | 6 | FALSE | FALSE |
| robust_up | BP | GO:1905710 | positive regulation of membrane permeability | 6/1235 | 40/10880 | 0.298678947412538 | 0.999997914989212 | 0.999997914989212 | JAM3/BAX/IER3/ZNF205/MPV17L/BAK1 | 6 | FALSE | FALSE |
| robust_up | BP | GO:0031397 | negative regulation of protein ubiquitination | 9/1235 | 64/10880 | 0.299340245566718 | 0.999997914989212 | 0.999997914989212 | BEX4/BEX1/ISG15/MAD2L1/SIRT7/IVNS1ABP/USP4/BEX | 9 | FALSE | FALSE |
| robust_up | BP | GO:0042982 | amyloid precursor protein metabolic process | 9/1235 | 64/10880 | 0.299340245566718 | 0.999997914989212 | 0.999997914989212 | SORL1/APOA1/NECAB3/CLU/ITM2C/GGA3/PIN1/NECAB | 9 | FALSE | FALSE |
| robust_up | BP | GO:0006576 | biogenic amine metabolic process | 7/1235 | 48/10880 | 0.300095488912027 | 0.999997914989212 | 0.999997914989212 | ODC1/HPRT1/OAZ2/SMS/HAND2/SNCA/AZIN2 | 7 | FALSE | FALSE |
| robust_up | BP | GO:0014009 | glial cell proliferation | 7/1235 | 48/10880 | 0.300095488912027 | 0.999997914989212 | 0.999997914989212 | IL34/GFAP/ATXN1/CLU/ORC3/PENK/VEGFC | 7 | FALSE | FALSE |
| robust_up | BP | GO:0046425 | regulation of receptor signaling pathway via JAK-STAT | 7/1235 | 48/10880 | 0.300095488912027 | 0.999997914989212 | 0.999997914989212 | OCIAD1/PARP14/PTPRC/WDR48/GADD45A/CAMK2A/KIT | 7 | FALSE | FALSE |
| robust_up | BP | GO:0046470 | phosphatidylcholine metabolic process | 7/1235 | 48/10880 | 0.300095488912027 | 0.999997914989212 | 0.999997914989212 | APOA1/SLC44A3/SLC44A2/CHKA/CEPT1/ENPP2/MBOAT | 7 | FALSE | FALSE |
| robust_up | BP | GO:0046902 | regulation of mitochondrial membrane permeability | 7/1235 | 48/10880 | 0.300095488912027 | 0.999997914989212 | 0.999997914989212 | BAX/IER3/ZNF205/CAMK2A/NOL3/MPV17L/BAK1 | 7 | FALSE | FALSE |
| robust_up | BP | GO:0060420 | regulation of heart growth | 7/1235 | 48/10880 | 0.300095488912027 | 0.999997914989212 | 0.999997914989212 | RGS2/RGS4/PAK1/MEF2C/TBX5/CCNB1/COL14A1 | 7 | FALSE | FALSE |
| robust_up | BP | GO:0001578 | microtubule bundle formation | 8/1235 | 56/10880 | 0.300149650475727 | 0.999997914989212 | 0.999997914989212 | TTLL1/BBS2/ZMYND12/CCDC40/NAV1/SPACA9/BBOF1/S | 8 | FALSE | FALSE |
| robust_up | BP | GO:0051092 | positive regulation of NF-kappaB transcription factor act | 8/1235 | 56/10880 | 0.300149650475727 | 0.999997914989212 | 0.999997914989212 | CLU/PRDX3/CAMK2A/TRAF2/CIB1/ARHGEF2/NOD1/RNF | 8 | FALSE | FALSE |
| robust_up | BP | GO:0002716 | negative regulation of natural killer cell mediated immun | 3/1235 | 17/10880 | 0.302738529708951 | 0.999997914989212 | 0.999997914989212 | INPP5D/HLA-B/KLRD1 | 3 | FALSE | FALSE |
| robust_up | BP | GO:0002726 | positive regulation of T cell cytokine production | 3/1235 | 17/10880 | 0.302738529708951 | 0.999997914989212 | 0.999997914989212 | B2M/RSAD2/TRAF2 | 3 | FALSE | FALSE |

| set | ONTOLOGY | ID | Description | GeneRatio | BgRatio | pvalue | p.adjust | qvalue | geneID | Count | contains_NPPA | contains_NPPB |
|---|---|---|---|---|---|---|---|---|---|---|---|---|
| robust_up | BP | GO:0009069 | serine family amino acid metabolic process | 3/1235 | 17/10880 | 0.302738529708951 | 0.999997914989212 | 0.999997914989212 | SDSL/PSPH/SERINC5 | 3 | FALSE | FALSE |
| robust_up | BP | GO:0030325 | adrenal gland development | 3/1235 | 17/10880 | 0.302738529708951 | 0.999997914989212 | 0.999997914989212 | APOA1/MDK/NR3C1 | 3 | FALSE | FALSE |
| robust_up | BP | GO:0031069 | hair follicle morphogenesis | 3/1235 | 17/10880 | 0.302738529708951 | 0.999997914989212 | 0.999997914989212 | EXT1/TMEM79/GORAB | 3 | FALSE | FALSE |
| robust_up | BP | GO:0032703 | negative regulation of interleukin-2 production | 3/1235 | 17/10880 | 0.302738529708951 | 0.999997914989212 | 0.999997914989212 | GBP1/HOMER2/PTPRC | 3 | FALSE | FALSE |
| robust_up | BP | GO:0035929 | steroid hormone secretion | 3/1235 | 17/10880 | 0.302738529708951 | 0.999997914989212 | 0.999997914989212 | POMC/CRY2/INHBA | 3 | FALSE | FALSE |
| robust_up | BP | GO:0035988 | chondrocyte proliferation | 3/1235 | 17/10880 | 0.302738529708951 | 0.999997914989212 | 0.999997914989212 | EXT1/FGFR3/PBXIP1 | 3 | FALSE | FALSE |
| robust_up | BP | GO:0045953 | negative regulation of natural killer cell mediated cytoto | 3/1235 | 17/10880 | 0.302738529708951 | 0.999997914989212 | 0.999997914989212 | INPP5D/HLA-B/KLRD1 | 3 | FALSE | FALSE |
| robust_up | BP | GO:0045987 | positive regulation of smooth muscle contraction | 3/1235 | 17/10880 | 0.302738529708951 | 0.999997914989212 | 0.999997914989212 | MYOCD/KIT/ITGA2 | 3 | FALSE | FALSE |
| robust_up | BP | GO:0048490 | anterograde synaptic vesicle transport | 3/1235 | 17/10880 | 0.302738529708951 | 0.999997914989212 | 0.999997914989212 | AP3M2/BLOC1S5/BLOC1S4 | 3 | FALSE | FALSE |
| robust_up | BP | GO:0050927 | positive regulation of positive chemotaxis | 3/1235 | 17/10880 | 0.302738529708951 | 0.999997914989212 | 0.999997914989212 | F3/VEGFC/ITGA2 | 3 | FALSE | FALSE |
| robust_up | BP | GO:0070230 | positive regulation of lymphocyte apoptotic process | 3/1235 | 17/10880 | 0.302738529708951 | 0.999997914989212 | 0.999997914989212 | BAX/ADAM8/BBC3 | 3 | FALSE | FALSE |
| robust_up | BP | GO:0071103 | DNA conformation change | 3/1235 | 17/10880 | 0.302738529708951 | 0.999997914989212 | 0.999997914989212 | HMGB3/MTERF1/HMGB2 | 3 | FALSE | FALSE |
| robust_up | BP | GO:0072574 | hepatocyte proliferation | 3/1235 | 17/10880 | 0.302738529708951 | 0.999997914989212 | 0.999997914989212 | HPN/MDK/PTN | 3 | FALSE | FALSE |
| robust_up | BP | GO:0072575 | epithelial cell proliferation involved in liver morphogene | 3/1235 | 17/10880 | 0.302738529708951 | 0.999997914989212 | 0.999997914989212 | HPN/MDK/PTN | 3 | FALSE | FALSE |
| robust_up | BP | GO:0090103 | cochlea morphogenesis | 3/1235 | 17/10880 | 0.302738529708951 | 0.999997914989212 | 0.999997914989212 | HPN/FZD2/CTHRC1 | 3 | FALSE | FALSE |
| robust_up | BP | GO:0095500 | acetylcholine receptor signaling pathway | 3/1235 | 17/10880 | 0.302738529708951 | 0.999997914989212 | 0.999997914989212 | LY6E/CHRM2/AGRN | 3 | FALSE | FALSE |
| robust_up | BP | GO:0099514 | synaptic vesicle cytoskeletal transport | 3/1235 | 17/10880 | 0.302738529708951 | 0.999997914989212 | 0.999997914989212 | AP3M2/BLOC1S5/BLOC1S4 | 3 | FALSE | FALSE |
| robust_up | BP | GO:0099517 | synaptic vesicle transport along microtubule | 3/1235 | 17/10880 | 0.302738529708951 | 0.999997914989212 | 0.999997914989212 | AP3M2/BLOC1S5/BLOC1S4 | 3 | FALSE | FALSE |
| robust_up | BP | GO:1901380 | negative regulation of potassium ion transmembrane tr | 3/1235 | 17/10880 | 0.302738529708951 | 0.999997914989212 | 0.999997914989212 | SUMO1/RGS4/BIN1 | 3 | FALSE | FALSE |
| robust_up | BP | GO:1904505 | regulation of telomere maintenance in response to DN | 3/1235 | 17/10880 | 0.302738529708951 | 0.999997914989212 | 0.999997914989212 | RUVBL1/TFPT/INO80C | 3 | FALSE | FALSE |
| robust_up | BP | GO:0003015 | heart process | 26/1235 | 205/10880 | 0.302802695057215 | 0.999997914989212 | 0.999997914989212 | SCN2B/EXT1/RGS2/NPPA/IRX5/MYL2/PPCS/TNNI3/TNN | 26 | TRUE | FALSE |
| robust_up | BP | GO:0051052 | regulation of DNA metabolic process | 47/1235 | 383/10880 | 0.304737384408185 | 0.999997914989212 | 0.999997914989212 | BAX/CBX8/HELB/MEAF6/DYNLL1/PARP3/FBXO4/RFC4/ | 47 | FALSE | FALSE |
| robust_up | BP | GO:0098754 | detoxification | 13/1235 | 97/10880 | 0.305029089955564 | 0.999997914989212 | 0.999997914989212 | PXDNL/SLC30A1/IPCEF1/SOD1/ADH5/SESN2/PRDX3/SO | 13 | FALSE | FALSE |
| robust_up | BP | GO:0072655 | establishment of protein localization to mitochondrion | 15/1235 | 114/10880 | 0.311315293855395 | 0.999997914989212 | 0.999997914989212 | BAX/PAM16/COX18/GDAP1/UBL5/TIMM29/MTX2/SIRT4 | 15 | FALSE | FALSE |
| robust_up | BP | GO:1903320 | regulation of protein modification by small protein conj | 26/1235 | 206/10880 | 0.311840515524423 | 0.999997914989212 | 0.999997914989212 | HMG20A/BEX4/ARRDC3/BEX1/FBXO4/ISG15/COPS7B/M | 26 | FALSE | FALSE |
| robust_up | BP | GO:0010562 | positive regulation of phosphorus metabolic process | 28/1235 | 223/10880 | 0.313148077979741 | 0.999997914989212 | 0.999997914989212 | UNC119/ZNF268/IL34/CTF1/PARP14/PTPRC/APLN/PARP | 28 | FALSE | FALSE |
| robust_up | BP | GO:0045937 | positive regulation of phosphate metabolic process | 28/1235 | 223/10880 | 0.313148077979741 | 0.999997914989212 | 0.999997914989212 | UNC119/ZNF268/IL34/CTF1/PARP14/PTPRC/APLN/PARP | 28 | FALSE | FALSE |
| robust_up | BP | GO:0002824 | positive regulation of adaptive immune response based | 10/1235 | 73/10880 | 0.313268909073818 | 0.999997914989212 | 0.999997914989212 | PTPRC/B2M/KMT5C/MSH2/PMS2/RSAD2/TRAF2/HLA-B/ | 10 | FALSE | FALSE |
| robust_up | BP | GO:1904064 | positive regulation of cation transmembrane transport | 10/1235 | 73/10880 | 0.313268909073818 | 0.999997914989212 | 0.999997914989212 | BAX/NPPA/THY1/CXCL9/NOS1/TOR2A/FXYD1/BAK1/SN | 10 | TRUE | FALSE |
| robust_up | BP | GO:0001662 | behavioral fear response | 4/1235 | 25/10880 | 0.313869254426178 | 0.999997914989212 | 0.999997914989212 | VDAC3/MDK/PENK/MEF2C | 4 | FALSE | FALSE |
| robust_up | BP | GO:0045143 | homologous chromosome segregation | 4/1235 | 25/10880 | 0.313869254426178 | 0.999997914989212 | 0.999997914989212 | AGO4/SIRT7/MAEL/MCMDC2 | 4 | FALSE | FALSE |
| robust_up | BP | GO:0045494 | photoreceptor cell maintenance | 4/1235 | 25/10880 | 0.313869254426178 | 0.999997914989212 | 0.999997914989212 | BBS10/BBS2/CIB2/NPHP3 | 4 | FALSE | FALSE |
| robust_up | BP | GO:0051955 | regulation of amino acid transport | 4/1235 | 25/10880 | 0.313869254426178 | 0.999997914989212 | 0.999997914989212 | RGS2/RGS4/SLC43A2/SNCA | 4 | FALSE | FALSE |
| robust_up | BP | GO:0071392 | cellular response to estradiol stimulus | 4/1235 | 25/10880 | 0.313869254426178 | 0.999997914989212 | 0.999997914989212 | HNRNPD/ESR1/SRD5A1/ITGA2 | 4 | FALSE | FALSE |
| robust_up | BP | GO:1902624 | positive regulation of neutrophil migration | 4/1235 | 25/10880 | 0.313869254426178 | 0.999997914989212 | 0.999997914989212 | ADAM8/C1QBP/MDK/CD74 | 4 | FALSE | FALSE |
| robust_up | BP | GO:1903241 | U2-type prespliceosome assembly | 4/1235 | 25/10880 | 0.313869254426178 | 0.999997914989212 | 0.999997914989212 | SNRPB2/SF3B6/SF3A2/RBMX2 | 4 | FALSE | FALSE |
| robust_up | BP | GO:0042391 | regulation of membrane potential | 34/1235 | 274/10880 | 0.315276615793229 | 0.999997914989212 | 0.999997914989212 | TSPAN9/SCN2B/BAX/NPPA/GRM1/BBS10/SLC25A27/SU | 34 | TRUE | FALSE |
| robust_up | BP | GO:0006720 | isoprenoid metabolic process | 9/1235 | 65/10880 | 0.315637082971601 | 0.999997914989212 | 0.999997914989212 | DPM1/PNPLA4/ADH5/PECR/CYP26B1/DPM3/PHYH/SRD[illegible] | 9 | FALSE | FALSE |
| robust_up | BP | GO:0014013 | regulation of gliogenesis | 9/1235 | 65/10880 | 0.315637082971601 | 0.999997914989212 | 0.999997914989212 | IL34/GFAP/ATXN1/TENM4/CLCN2/MDK/VEGFC/PTN/BIN | 9 | FALSE | FALSE |
| robust_up | BP | GO:0055017 | cardiac muscle tissue growth | 9/1235 | 65/10880 | 0.315637082971601 | 0.999997914989212 | 0.999997914989212 | RGS2/NPPA/TENM4/RGS4/PAK1/MEF2C/TBX5/CCNB1/C | 9 | TRUE | FALSE |
| robust_up | BP | GO:0044703 | multi-organism reproductive process | 17/1235 | 131/10880 | 0.31589961769779 | 0.999997914989212 | 0.999997914989212 | RGS2/DDO/NPPA/COL16A1/PRDM1/IL11RA/ESR1/C1QB | 17 | TRUE | FALSE |
| robust_up | BP | GO:0000101 | sulfur amino acid transport | 2/1235 | 10/10880 | 0.316477754568204 | 0.999997914989212 | 0.999997914989212 | SLC43A2/SLC22A4 | 2 | FALSE | FALSE |
| robust_up | BP | GO:0002091 | negative regulation of receptor internalization | 2/1235 | 10/10880 | 0.316477754568204 | 0.999997914989212 | 0.999997914989212 | ANKRD13D/UBQLN2 | 2 | FALSE | FALSE |
| robust_up | BP | GO:0002468 | dendritic cell antigen processing and presentation | 2/1235 | 10/10880 | 0.316477754568204 | 0.999997914989212 | 0.999997914989212 | NOD1/CD74 | 2 | FALSE | FALSE |
| robust_up | BP | GO:0002830 | positive regulation of type 2 immune response | 2/1235 | 10/10880 | 0.316477754568204 | 0.999997914989212 | 0.999997914989212 | RSAD2/CD74 | 2 | FALSE | FALSE |
| robust_up | BP | GO:0003128 | heart field specification | 2/1235 | 10/10880 | 0.316477754568204 | 0.999997914989212 | 0.999997914989212 | EXT1/MEF2C | 2 | FALSE | FALSE |
| robust_up | BP | GO:0003413 | chondrocyte differentiation involved in endochondral | 2/1235 | 10/10880 | 0.316477754568204 | 0.999997914989212 | 0.999997914989212 | IFT80/COL27A1 | 2 | FALSE | FALSE |
| robust_up | BP | GO:0006590 | thyroid hormone generation | 2/1235 | 10/10880 | 0.316477754568204 | 0.999997914989212 | 0.999997914989212 | HPN/DIO2 | 2 | FALSE | FALSE |
| robust_up | BP | GO:0006646 | phosphatidylethanolamine biosynthetic process | 2/1235 | 10/10880 | 0.316477754568204 | 0.999997914989212 | 0.999997914989212 | CHKA/CEPT1 | 2 | FALSE | FALSE |
| robust_up | BP | GO:0007084 | mitotic nuclear membrane reassembly | 2/1235 | 10/10880 | 0.316477754568204 | 0.999997914989212 | 0.999997914989212 | REEP4/UBE2I | 2 | FALSE | FALSE |
| robust_up | BP | GO:0007530 | sex determination | 2/1235 | 10/10880 | 0.316477754568204 | 0.999997914989212 | 0.999997914989212 | GNRH1/SRD5A1 | 2 | FALSE | FALSE |
| robust_up | BP | GO:0009138 | pyrimidine nucleoside diphosphate metabolic process | 2/1235 | 10/10880 | 0.316477754568204 | 0.999997914989212 | 0.999997914989212 | CMPK2/DHODH | 2 | FALSE | FALSE |
| robust_up | BP | GO:0009170 | purine deoxyribonucleoside monophosphate metabolic | 2/1235 | 10/10880 | 0.316477754568204 | 0.999997914989212 | 0.999997914989212 | DNPH1/GUK1 | 2 | FALSE | FALSE |
| robust_up | BP | GO:0009188 | ribonucleoside diphosphate biosynthetic process | 2/1235 | 10/10880 | 0.316477754568204 | 0.999997914989212 | 0.999997914989212 | GUK1/DHODH | 2 | FALSE | FALSE |
| robust_up | BP | GO:0010524 | positive regulation of calcium ion transport into cytosol | 2/1235 | 10/10880 | 0.316477754568204 | 0.999997914989212 | 0.999997914989212 | BAX/BAK1 | 2 | FALSE | FALSE |
| robust_up | BP | GO:0014733 | regulation of skeletal muscle adaptation | 2/1235 | 10/10880 | 0.316477754568204 | 0.999997914989212 | 0.999997914989212 | CAMK2B/TNNI1 | 2 | FALSE | FALSE |
| robust_up | BP | GO:0015846 | polyamine transport | 2/1235 | 10/10880 | 0.316477754568204 | 0.999997914989212 | 0.999997914989212 | OAZ2/AZIN2 | 2 | FALSE | FALSE |
| robust_up | BP | GO:0016562 | protein import into peroxisome matrix, receptor recyclin | 2/1235 | 10/10880 | 0.316477754568204 | 0.999997914989212 | 0.999997914989212 | PEX1/PEX12 | 2 | FALSE | FALSE |
| robust_up | BP | GO:0032025 | response to cobalt ion | 2/1235 | 10/10880 | 0.316477754568204 | 0.999997914989212 | 0.999997914989212 | CASP8/CASP9 | 2 | FALSE | FALSE |
| robust_up | BP | GO:0032354 | response to follicle-stimulating hormone | 2/1235 | 10/10880 | 0.316477754568204 | 0.999997914989212 | 0.999997914989212 | INHBA/SRD5A1 | 2 | FALSE | FALSE |
| robust_up | BP | GO:0033148 | positive regulation of intracellular estrogen receptor si | 2/1235 | 10/10880 | 0.316477754568204 | 0.999997914989212 | 0.999997914989212 | PAK1/SKP2 | 2 | FALSE | FALSE |
| robust_up | BP | GO:0035865 | cellular response to potassium ion | 2/1235 | 10/10880 | 0.316477754568204 | 0.999997914989212 | 0.999997914989212 | DLG2/SOD1 | 2 | FALSE | FALSE |

| set | ONTOLOGY | ID | Description | GeneRatio | BgRatio | pvalue | p.adjust | qvalue | geneID | Count | contains_NPPA | contains_NPPB |
|---|---|---|---|---|---|---|---|---|---|---|---|---|
| robust_up | BP | GO:0040015 | negative regulation of multicellular organism growth | 2/1235 | 10/10880 | 0.316477754568204 | 0.999997914989212 | 0.999997914989212 | BBS2/LGMN | 2 | FALSE | FALSE |
| robust_up | BP | GO:0042276 | error-prone translesion synthesis | 2/1235 | 10/10880 | 0.316477754568204 | 0.999997914989212 | 0.999997914989212 | POLI/PRIMPOL | 2 | FALSE | FALSE |
| robust_up | BP | GO:0042492 | gamma-delta T cell differentiation | 2/1235 | 10/10880 | 0.316477754568204 | 0.999997914989212 | 0.999997914989212 | TCF7/PTPRC | 2 | FALSE | FALSE |
| robust_up | BP | GO:0042761 | very long-chain fatty acid biosynthetic process | 2/1235 | 10/10880 | 0.316477754568204 | 0.999997914989212 | 0.999997914989212 | TECRL/HACD4 | 2 | FALSE | FALSE |
| robust_up | BP | GO:0043691 | reverse cholesterol transport | 2/1235 | 10/10880 | 0.316477754568204 | 0.999997914989212 | 0.999997914989212 | APOA1/CLU | 2 | FALSE | FALSE |
| robust_up | BP | GO:0045040 | protein insertion into mitochondrial outer membrane | 2/1235 | 10/10880 | 0.316477754568204 | 0.999997914989212 | 0.999997914989212 | MTX2/TOMM7 | 2 | FALSE | FALSE |
| robust_up | BP | GO:0045837 | negative regulation of membrane potential | 2/1235 | 10/10880 | 0.316477754568204 | 0.999997914989212 | 0.999997914989212 | BAX/SLC25A27 | 2 | FALSE | FALSE |
| robust_up | BP | GO:0050812 | regulation of acyl-CoA biosynthetic process | 2/1235 | 10/10880 | 0.316477754568204 | 0.999997914989212 | 0.999997914989212 | SIRT4/SNCA | 2 | FALSE | FALSE |
| robust_up | BP | GO:0051791 | medium-chain fatty acid metabolic process | 2/1235 | 10/10880 | 0.316477754568204 | 0.999997914989212 | 0.999997914989212 | ACADM/CRAT | 2 | FALSE | FALSE |
| robust_up | BP | GO:0061523 | cilium disassembly | 2/1235 | 10/10880 | 0.316477754568204 | 0.999997914989212 | 0.999997914989212 | LRRC49/TTLL1 | 2 | FALSE | FALSE |
| robust_up | BP | GO:0070193 | synaptonemal complex organization | 2/1235 | 10/10880 | 0.316477754568204 | 0.999997914989212 | 0.999997914989212 | AGO4/MCMDC2 | 2 | FALSE | FALSE |
| robust_up | BP | GO:0070922 | RISC complex assembly | 2/1235 | 10/10880 | 0.316477754568204 | 0.999997914989212 | 0.999997914989212 | AGO4/AGO1 | 2 | FALSE | FALSE |
| robust_up | BP | GO:0071732 | cellular response to nitric oxide | 2/1235 | 10/10880 | 0.316477754568204 | 0.999997914989212 | 0.999997914989212 | HNRNPD/TRAF2 | 2 | FALSE | FALSE |
| robust_up | BP | GO:0071872 | cellular response to epinephrine stimulus | 2/1235 | 10/10880 | 0.316477754568204 | 0.999997914989212 | 0.999997914989212 | SNCA/SRD5A1 | 2 | FALSE | FALSE |
| robust_up | BP | GO:0090084 | negative regulation of inclusion body assembly | 2/1235 | 10/10880 | 0.316477754568204 | 0.999997914989212 | 0.999997914989212 | SORL1/DNAJB2 | 2 | FALSE | FALSE |
| robust_up | BP | GO:0101024 | mitotic nuclear membrane organization | 2/1235 | 10/10880 | 0.316477754568204 | 0.999997914989212 | 0.999997914989212 | REEP4/UBE2I | 2 | FALSE | FALSE |
| robust_up | BP | GO:0141005 | transposable element silencing by heterochromatin for | 2/1235 | 10/10880 | 0.316477754568204 | 0.999997914989212 | 0.999997914989212 | SMYD5/MAEL | 2 | FALSE | FALSE |
| robust_up | BP | GO:1903867 | extraembryonic membrane development | 2/1235 | 10/10880 | 0.316477754568204 | 0.999997914989212 | 0.999997914989212 | HTRA1/PAXIP1 | 2 | FALSE | FALSE |
| robust_up | BP | GO:1904179 | positive regulation of adipose tissue development | 2/1235 | 10/10880 | 0.316477754568204 | 0.999997914989212 | 0.999997914989212 | SORL1/NMNAT1 | 2 | FALSE | FALSE |
| robust_up | BP | GO:1904350 | regulation of protein catabolic process in the vacuole | 2/1235 | 10/10880 | 0.316477754568204 | 0.999997914989212 | 0.999997914989212 | MFSD8/GGA3 | 2 | FALSE | FALSE |
| robust_up | BP | GO:1904779 | regulation of protein localization to centrosome | 2/1235 | 10/10880 | 0.316477754568204 | 0.999997914989212 | 0.999997914989212 | BICD1/NSFL1C | 2 | FALSE | FALSE |
| robust_up | BP | GO:1905208 | negative regulation of cardiocyte differentiation | 2/1235 | 10/10880 | 0.316477754568204 | 0.999997914989212 | 0.999997914989212 | HDAC3/FZD7 | 2 | FALSE | FALSE |
| robust_up | BP | GO:2000846 | regulation of corticosteroid hormone secretion | 2/1235 | 10/10880 | 0.316477754568204 | 0.999997914989212 | 0.999997914989212 | POMC/CRY2 | 2 | FALSE | FALSE |
| robust_up | BP | GO:0032438 | melanosome organization | 5/1235 | 33/10880 | 0.318227709261892 | 0.999997914989212 | 0.999997914989212 | KIF13A/TYRP1/BLOC1S5/BLOC1S4/HPS4 | 5 | FALSE | FALSE |
| robust_up | BP | GO:0046456 | icosanoid biosynthetic process | 5/1235 | 33/10880 | 0.318227709261892 | 0.999997914989212 | 0.999997914989212 | MGST3/PTGDS/CASP1/CTHRC1/CD74 | 5 | FALSE | FALSE |
| robust_up | BP | GO:0050906 | detection of stimulus involved in sensory perception | 5/1235 | 33/10880 | 0.318227709261892 | 0.999997914989212 | 0.999997914989212 | HPN/SEMA5B/PLCB2/KIT/ITGA2 | 5 | FALSE | FALSE |
| robust_up | BP | GO:0071548 | response to dexamethasone | 5/1235 | 33/10880 | 0.318227709261892 | 0.999997914989212 | 0.999997914989212 | FECH/HDAC3/NR3C1/CASP9/SRD5A1 | 5 | FALSE | FALSE |
| robust_up | BP | GO:1902110 | positive regulation of mitochondrial membrane permeab | 5/1235 | 33/10880 | 0.318227709261892 | 0.999997914989212 | 0.999997914989212 | BAX/IER3/ZNF205/MPV17L/BAK1 | 5 | FALSE | FALSE |
| robust_up | BP | GO:1990000 | amyloid fibril formation | 5/1235 | 33/10880 | 0.318227709261892 | 0.999997914989212 | 0.999997914989212 | PFDN4/PFDN2/B2M/CLU/SNCA | 5 | FALSE | FALSE |
| robust_up | BP | GO:0006816 | calcium ion transport | 31/1235 | 249/10880 | 0.318653381567481 | 0.999997914989212 | 0.999997914989212 | BAX/CAMK2B/NPPA/THY1/ORAI3/CXCL9/EPB41/SUMO1 | 31 | TRUE | FALSE |
| robust_up | BP | GO:0002707 | negative regulation of lymphocyte mediated immunity | 6/1235 | 41/10880 | 0.319461192688812 | 0.999997914989212 | 0.999997914989212 | SPN/PARP3/INPP5D/PTPRC/HLA-B/KLRD1 | 6 | FALSE | FALSE |
| robust_up | BP | GO:0006636 | unsaturated fatty acid biosynthetic process | 6/1235 | 41/10880 | 0.319461192688812 | 0.999997914989212 | 0.999997914989212 | EHHADH/PTGDS/DECR2/SCP2/CTHRC1/CD74 | 6 | FALSE | FALSE |
| robust_up | BP | GO:0016101 | diterpenoid metabolic process | 6/1235 | 41/10880 | 0.319461192688812 | 0.999997914989212 | 0.999997914989212 | PNPLA4/ADH5/PECR/CYP26B1/SRD5A1/CYP4V2 | 6 | FALSE | FALSE |
| robust_up | BP | GO:0022617 | extracellular matrix disassembly | 6/1235 | 41/10880 | 0.319461192688812 | 0.999997914989212 | 0.999997914989212 | HPN/ADAM8/MMP15/FSCN1/PBXIP1/KIF9 | 6 | FALSE | FALSE |
| robust_up | BP | GO:0030219 | megakaryocyte differentiation | 6/1235 | 41/10880 | 0.319461192688812 | 0.999997914989212 | 0.999997914989212 | MTURN/PRMT1/CIB1/MEF2C/HMGB2/KIT | 6 | FALSE | FALSE |
| robust_up | BP | GO:0060135 | maternal process involved in female pregnancy | 6/1235 | 41/10880 | 0.319461192688812 | 0.999997914989212 | 0.999997914989212 | RGS2/PRDM1/ESR1/PRDX3/PTN/ADCY7 | 6 | FALSE | FALSE |
| robust_up | BP | GO:1901607 | alpha-amino acid biosynthetic process | 6/1235 | 41/10880 | 0.319461192688812 | 0.999997914989212 | 0.999997914989212 | PYCR2/ALDH18A1/PSPH/MTAP/PYCR3/SERINC5 | 6 | FALSE | FALSE |
| robust_up | BP | GO:0002460 | adaptive immune response based on somatic recombina | 25/1235 | 199/10880 | 0.325027205138664 | 0.999997914989212 | 0.999997914989212 | UNG/HPRT1/SPN/STAT4/KLHL6/PARP3/INPP5D/PTPRC/ | 25 | FALSE | FALSE |
| robust_up | BP | GO:0002698 | negative regulation of immune effector process | 11/1235 | 82/10880 | 0.325292274384549 | 0.999997914989212 | 0.999997914989212 | NLRX1/APOA1/SPN/PARP3/INPP5D/PTPRC/CLU/CUEDC2 | 11 | FALSE | FALSE |
| robust_up | BP | GO:0018108 | peptidyl-tyrosine phosphorylation | 11/1235 | 82/10880 | 0.325292274384549 | 0.999997914989212 | 0.999997914989212 | UNC119/CTF1/PARP14/PARP9/SRCIN1/EPHA7/FGFR3/A[illegible] | 11 | FALSE | FALSE |
| robust_up | BP | GO:0009612 | response to mechanical stimulus | 20/1235 | 157/10880 | 0.325922664194156 | 0.999997914989212 | 0.999997914989212 | NPPA/HPN/CRADD/ATAT1/PSPH/TMC7/PKD1L2/MDK/X[illegible] | 20 | TRUE | FALSE |
| robust_up | BP | GO:0006261 | DNA-templated DNA replication | 17/1235 | 132/10880 | 0.327419086925263 | 0.999997914989212 | 0.999997914989212 | ORC2/ORC6/HELB/RECQL/DYNLL1/RFC4/PNKP/RECQL | 17 | FALSE | FALSE |
| robust_up | BP | GO:0046390 | ribose phosphate biosynthetic process | 17/1235 | 132/10880 | 0.327419086925263 | 0.999997914989212 | 0.999997914989212 | NPPA/HPRT1/NDUFB8/NDUFV3/NDUFB5/GUK1/MT-ND | 17 | TRUE | FALSE |
| robust_up | BP | GO:0043065 | positive regulation of apoptotic process | 49/1235 | 404/10880 | 0.330779601590561 | 0.999997914989212 | 0.999997914989212 | BAX/ZNF268/PHLDA1/PNMA1/MAGED1/ADAM8/INPP5D | 49 | FALSE | FALSE |
| robust_up | BP | GO:0051146 | striated muscle cell differentiation | 30/1235 | 242/10880 | 0.331132453448917 | 0.999997914989212 | 0.999997914989212 | PTGFRN/HDAC9/MYOCD/RGS2/NPPA/FHOD3/MYL2/CXC | 30 | TRUE | FALSE |
| robust_up | BP | GO:0003333 | amino acid transmembrane transport | 9/1235 | 66/10880 | 0.33211448083828 | 0.999997914989212 | 0.999997914989212 | RGS2/GRM1/GFAP/SLC6A13/RGS4/SLC43A2/SLC22A4/T | 9 | FALSE | FALSE |
| robust_up | BP | GO:0060291 | long-term synaptic potentiation | 9/1235 | 66/10880 | 0.33211448083828 | 0.999997914989212 | 0.999997914989212 | CAMK2B/GFAP/MME/C22orf39/CAMK2A/PTN/PLK2/LG | 9 | FALSE | FALSE |
| robust_up | BP | GO:0097305 | response to alcohol | 23/1235 | 183/10880 | 0.333512866203576 | 0.999997914989212 | 0.999997914989212 | ANXA7/RGS2/CCND1/FECH/NR0B2/RECQL5/PTPRC/HNR | 23 | FALSE | FALSE |
| robust_up | BP | GO:0009581 | detection of external stimulus | 8/1235 | 58/10880 | 0.335297665451283 | 0.999997914989212 | 0.999997914989212 | UNC119/PLEKHB1/FECH/HPN/SEMA5B/PKD1L2/KIT/ITG | 8 | FALSE | FALSE |
| robust_up | BP | GO:0090559 | regulation of membrane permeability | 8/1235 | 58/10880 | 0.335297665451283 | 0.999997914989212 | 0.999997914989212 | JAM3/BAX/IER3/ZNF205/CAMK2A/NOL3/MPV17L/BAK1 | 8 | FALSE | FALSE |
| robust_up | BP | GO:1901568 | fatty acid derivative metabolic process | 8/1235 | 58/10880 | 0.335297665451283 | 0.999997914989212 | 0.999997914989212 | TYRP1/HSD17B12/EHHADH/ACSL6/DLD/PECR/SCP2/CBR | 8 | FALSE | FALSE |
| robust_up | BP | GO:0001916 | positive regulation of T cell mediated cytotoxicity | 3/1235 | 18/10880 | 0.335403156751965 | 0.999997914989212 | 0.999997914989212 | PTPRC/B2M/HLA-B | 3 | FALSE | FALSE |
| robust_up | BP | GO:0006744 | ubiquinone biosynthetic process | 3/1235 | 18/10880 | 0.335403156751965 | 0.999997914989212 | 0.999997914989212 | RTN4IP1/COQ8B/COQ4 | 3 | FALSE | FALSE |
| robust_up | BP | GO:0032692 | negative regulation of interleukin-1 production | 3/1235 | 18/10880 | 0.335403156751965 | 0.999997914989212 | 0.999997914989212 | APOA1/HDAC3/CARD8 | 3 | FALSE | FALSE |
| robust_up | BP | GO:0034377 | plasma lipoprotein particle assembly | 3/1235 | 18/10880 | 0.335403156751965 | 0.999997914989212 | 0.999997914989212 | PRKACB/APOA1/FECH | 3 | FALSE | FALSE |
| robust_up | BP | GO:0042308 | negative regulation of protein import into nucleus | 3/1235 | 18/10880 | 0.335403156751965 | 0.999997914989212 | 0.999997914989212 | MDFIC/PKIA/SUMO1 | 3 | FALSE | FALSE |
| robust_up | BP | GO:0042659 | regulation of cell fate specification | 3/1235 | 18/10880 | 0.335403156751965 | 0.999997914989212 | 0.999997914989212 | MTA3/FZD7/MTA1 | 3 | FALSE | FALSE |
| robust_up | BP | GO:0045649 | regulation of macrophage differentiation | 3/1235 | 18/10880 | 0.335403156751965 | 0.999997914989212 | 0.999997914989212 | IL34/INHBA/CASP8 | 3 | FALSE | FALSE |
| robust_up | BP | GO:0046337 | phosphatidylethanolamine metabolic process | 3/1235 | 18/10880 | 0.335403156751965 | 0.999997914989212 | 0.999997914989212 | NAPEPLD/CHKA/CEPT1 | 3 | FALSE | FALSE |
| robust_up | BP | GO:0046835 | carbohydrate phosphorylation | 3/1235 | 18/10880 | 0.335403156751965 | 0.999997914989212 | 0.999997914989212 | FGGY/RBKS/TKFC | 3 | FALSE | FALSE |
| robust_up | BP | GO:0050926 | regulation of positive chemotaxis | 3/1235 | 18/10880 | 0.335403156751965 | 0.999997914989212 | 0.999997914989212 | F3/VEGFC/ITGA2 | 3 | FALSE | FALSE |
| robust_up | BP | GO:0070977 | bone maturation | 3/1235 | 18/10880 | 0.335403156751965 | 0.999997914989212 | 0.999997914989212 | EXT1/FGFR3/IFT80 | 3 | FALSE | FALSE |

| set | ONTOLOGY | ID | Description | GeneRatio | BgRatio | pvalue | p.adjust | qvalue | geneID | Count | contains_NPPA | contains_NPPB |
|---|---|---|---|---|---|---|---|---|---|---|---|---|
| robust_up | BP | GO:0090023 | positive regulation of neutrophil chemotaxis | 3/1235 | 18/10880 | 0.335403156751965 | 0.999997914989212 | 0.999997914989212 | C1QBP/MDK/CD74 | 3 | FALSE | FALSE |
| robust_up | BP | GO:1901663 | quinone biosynthetic process | 3/1235 | 18/10880 | 0.335403156751965 | 0.999997914989212 | 0.999997914989212 | RTN4IP1/COQ8B/COQ4 | 3 | FALSE | FALSE |
| robust_up | BP | GO:0014902 | myotube differentiation | 12/1235 | 91/10880 | 0.335829402792508 | 0.999997914989212 | 0.999997914989212 | PTGFRN/HDAC9/MYOCD/CXCL9/MYEF2/DYRK1B/NOS1/ | 12 | FALSE | FALSE |
| robust_up | BP | GO:0051053 | negative regulation of DNA metabolic process | 12/1235 | 91/10880 | 0.335829402792508 | 0.999997914989212 | 0.999997914989212 | HELB/DYNLL1/PARP3/NMNAT1/MAGEF1/RECQL5/C1QB | 12 | FALSE | FALSE |
| robust_up | BP | GO:1902749 | regulation of cell cycle G2/M phase transition | 12/1235 | 91/10880 | 0.335829402792508 | 0.999997914989212 | 0.999997914989212 | CCND1/BRSK1/PKIA/CDC25A/IER3/SYF2/CDK5RAP3/IN | 12 | FALSE | FALSE |
| robust_up | BP | GO:0055001 | muscle cell development | 20/1235 | 158/10880 | 0.336552847923287 | 0.999997914989212 | 0.999997914989212 | HDAC9/RGS2/NPPA/FHOD3/MYL2/CACNA2D2/TMEM18 | 20 | TRUE | FALSE |
| robust_up | BP | GO:0002931 | response to ischemia | 7/1235 | 50/10880 | 0.338158477230704 | 0.999997914989212 | 0.999997914989212 | UCHL1/CAMK2A/NOL3/CIB1/MEF2C/SIRT5/CASP9 | 7 | FALSE | FALSE |
| robust_up | BP | GO:0039532 | negative regulation of cytoplasmic pattern recognition r | 7/1235 | 50/10880 | 0.338158477230704 | 0.999997914989212 | 0.999997914989212 | NLRX1/PCBP2/LYPLAL1/C1QBP/CARD8/TKFC/DHX58 | 7 | FALSE | FALSE |
| robust_up | BP | GO:0050435 | amyloid-beta metabolic process | 7/1235 | 50/10880 | 0.338158477230704 | 0.999997914989212 | 0.999997914989212 | SORL1/APOA1/MME/CLU/GGA3/PIN1/BIN1 | 7 | FALSE | FALSE |
| robust_up | BP | GO:1901988 | negative regulation of cell cycle phase transition | 24/1235 | 192/10880 | 0.338874168364108 | 0.999997914989212 | 0.999997914989212 | CCND1/BRSK1/FBXO4/RPS27L/PRMT2/DACT1/MAD2L1/ | 24 | FALSE | FALSE |
| robust_up | BP | GO:0030098 | lymphocyte differentiation | 34/1235 | 277/10880 | 0.339284482042305 | 0.999997914989212 | 0.999997914989212 | HDAC9/BAX/HMGB3/SPN/STAT4/TCF7/RABL3/PRDM1/A | 34 | FALSE | FALSE |
| robust_up | BP | GO:0010389 | regulation of G2/M transition of mitotic cell cycle | 11/1235 | 83/10880 | 0.340068892682591 | 0.999997914989212 | 0.999997914989212 | CCND1/BRSK1/PKIA/CDC25A/IER3/SYF2/CDK5RAP3/IN | 11 | FALSE | FALSE |
| robust_up | BP | GO:0018212 | peptidyl-tyrosine modification | 11/1235 | 83/10880 | 0.340068892682591 | 0.999997914989212 | 0.999997914989212 | UNC119/CTF1/PARP14/PARP9/SRCIN1/EPHA7/FGFR3/A[illegible] | 11 | FALSE | FALSE |
| robust_up | BP | GO:1990748 | cellular detoxification | 11/1235 | 83/10880 | 0.340068892682591 | 0.999997914989212 | 0.999997914989212 | PXDNL/IPCEF1/SOD1/ADH5/SESN2/PRDX3/SOD3/MGST3 | 11 | FALSE | FALSE |
| robust_up | BP | GO:0015837 | amine transport | 6/1235 | 42/10880 | 0.340446145332313 | 0.999997914989212 | 0.999997914989212 | RGS2/RGS4/SLC43A2/SLC44A2/FLVCR1/SNCA | 6 | FALSE | FALSE |
| robust_up | BP | GO:0048645 | animal organ formation | 6/1235 | 42/10880 | 0.340446145332313 | 0.999997914989212 | 0.999997914989212 | EXT1/MKS1/FGF1/HAND2/MEF2C/TBX5 | 6 | FALSE | FALSE |
| robust_up | BP | GO:0001754 | eye photoreceptor cell differentiation | 4/1235 | 26/10880 | 0.340856307822131 | 0.999997914989212 | 0.999997914989212 | BBS10/THY1/TTC8/PRDM1 | 4 | FALSE | FALSE |
| robust_up | BP | GO:0002209 | behavioral defense response | 4/1235 | 26/10880 | 0.340856307822131 | 0.999997914989212 | 0.999997914989212 | VDAC3/MDK/PENK/MEF2C | 4 | FALSE | FALSE |
| robust_up | BP | GO:0006929 | substrate-dependent cell migration | 4/1235 | 26/10880 | 0.340856307822131 | 0.999997914989212 | 0.999997914989212 | ADAM8/PTPRC/VEGFC/ITGA2 | 4 | FALSE | FALSE |
| robust_up | BP | GO:0045724 | positive regulation of cilium assembly | 4/1235 | 26/10880 | 0.340856307822131 | 0.999997914989212 | 0.999997914989212 | KCTD17/WRAP73/IFT20/PPP1R35 | 4 | FALSE | FALSE |
| robust_up | BP | GO:0048806 | genitalia development | 4/1235 | 26/10880 | 0.340856307822131 | 0.999997914989212 | 0.999997914989212 | BAX/ESR1/BAK1/SRD5A1 | 4 | FALSE | FALSE |
| robust_up | BP | GO:0086011 | membrane repolarization during action potential | 4/1235 | 26/10880 | 0.340856307822131 | 0.999997914989212 | 0.999997914989212 | SCN2B/NOS1/KCNJ3/CACNB3 | 4 | FALSE | FALSE |
| robust_up | BP | GO:1904738 | vascular associated smooth muscle cell migration | 4/1235 | 26/10880 | 0.340856307822131 | 0.999997914989212 | 0.999997914989212 | MYOCD/PAK1/MEF2C/DOCK7 | 4 | FALSE | FALSE |
| robust_up | BP | GO:2000108 | positive regulation of leukocyte apoptotic process | 4/1235 | 26/10880 | 0.340856307822131 | 0.999997914989212 | 0.999997914989212 | BAX/ADAM8/MEF2C/BBC3 | 4 | FALSE | FALSE |
| robust_up | BP | GO:0001974 | blood vessel remodeling | 5/1235 | 34/10880 | 0.341683431817526 | 0.999997914989212 | 0.999997914989212 | BAX/EXT1/NOL3/BAK1/MEF2C | 5 | FALSE | FALSE |
| robust_up | BP | GO:0032731 | positive regulation of interleukin-1 beta production | 5/1235 | 34/10880 | 0.341683431817526 | 0.999997914989212 | 0.999997914989212 | HSPB1/CASP1/CASP8/CARD8/NOD1 | 5 | FALSE | FALSE |
| robust_up | BP | GO:0046530 | photoreceptor cell differentiation | 5/1235 | 34/10880 | 0.341683431817526 | 0.999997914989212 | 0.999997914989212 | BBS10/THY1/TTC8/PRDM1/IFT20 | 5 | FALSE | FALSE |
| robust_up | BP | GO:0048753 | pigment granule organization | 5/1235 | 34/10880 | 0.341683431817526 | 0.999997914989212 | 0.999997914989212 | KIF13A/TYRP1/BLOC1S5/BLOC1S4/HPS4 | 5 | FALSE | FALSE |
| robust_up | BP | GO:0045333 | cellular respiration | 33/1235 | 269/10880 | 0.343568013126118 | 0.999997914989212 | 0.999997914989212 | COX7A2L/NDUFB8/NDUFV3/XPO4/PFKL/COX8A/OAS1/G | 33 | FALSE | FALSE |
| robust_up | BP | GO:0043086 | negative regulation of catalytic activity | 16/1235 | 125/10880 | 0.343708621547609 | 0.999997914989212 | 0.999997914989212 | NPPA/THY1/PKIA/MAD2L1/PTPRC/GAPDH/PARP9/SRCI | 16 | TRUE | FALSE |
| robust_up | BP | GO:1903131 | mononuclear cell differentiation | 42/1235 | 346/10880 | 0.344262110983596 | 0.999997914989212 | 0.999997914989212 | HDAC9/BAX/IL34/HMGB3/SPN/STAT4/TCF7/RABL3/PRD | 42 | FALSE | FALSE |
| robust_up | BP | GO:0002367 | cytokine production involved in immune response | 10/1235 | 75/10880 | 0.344378709564592 | 0.999997914989212 | 0.999997914989212 | NLRX1/APOA1/B2M/CUEDC2/RSAD2/TRAF2/TRIL/KIT/N | 10 | FALSE | FALSE |
| robust_up | BP | GO:0002718 | regulation of cytokine production involved in immune r | 10/1235 | 75/10880 | 0.344378709564592 | 0.999997914989212 | 0.999997914989212 | NLRX1/APOA1/B2M/CUEDC2/RSAD2/TRAF2/TRIL/KIT/N | 10 | FALSE | FALSE |
| robust_up | BP | GO:0044706 | multi-multicellular organism process | 17/1235 | 134/10880 | 0.35075688920496 | 0.999997914989212 | 0.999997914989212 | RGS2/DDO/NPPA/COL16A1/PRDM1/IL11RA/ESR1/C1QB | 17 | TRUE | FALSE |
| robust_up | BP | GO:0072524 | pyridine-containing compound metabolic process | 19/1235 | 151/10880 | 0.352171403487883 | 0.999997914989212 | 0.999997914989212 | NMNAT1/XPO4/PFKL/SLC25A11/GAPDH/PARP9/NADK2/ | 19 | FALSE | FALSE |
| robust_up | BP | GO:0009582 | detection of abiotic stimulus | 8/1235 | 59/10880 | 0.353112573027977 | 0.999997914989212 | 0.999997914989212 | UNC119/PLEKHB1/FECH/HPN/SEMA5B/PKD1L2/KIT/ITG | 8 | FALSE | FALSE |
| robust_up | BP | GO:0018958 | phenol-containing compound metabolic process | 8/1235 | 59/10880 | 0.353112573027977 | 0.999997914989212 | 0.999997914989212 | TYRP1/HPRT1/HPN/DIO2/HAND2/FAH/SNCA/SRD5A1 | 8 | FALSE | FALSE |
| robust_up | BP | GO:0045661 | regulation of myoblast differentiation | 8/1235 | 59/10880 | 0.353112573027977 | 0.999997914989212 | 0.999997914989212 | MYOCD/CXCL9/EID2B/TRIP4/TMEM182/SMARCE1/MEF2 | 8 | FALSE | FALSE |
| robust_up | BP | GO:0051928 | positive regulation of calcium ion transport | 8/1235 | 59/10880 | 0.353112573027977 | 0.999997914989212 | 0.999997914989212 | BAX/THY1/CXCL9/TRPV3/CAMK2A/TOR2A/BAK1/SNCA | 8 | FALSE | FALSE |
| robust_up | BP | GO:0043068 | positive regulation of programmed cell death | 50/1235 | 416/10880 | 0.35365646639887 | 0.999997914989212 | 0.999997914989212 | BAX/ZNF268/PHLDA1/PNMA1/MAGED1/ADAM8/INPP5[illegible] | 50 | FALSE | FALSE |
| robust_up | BP | GO:0006814 | sodium ion transport | 16/1235 | 126/10880 | 0.355849459711786 | 0.999997914989212 | 0.999997914989212 | SCN2B/NPPA/SLC6A13/COMMD3/NOS1/TRPV3/SLC9A5/ | 16 | TRUE | FALSE |
| robust_up | BP | GO:0006937 | regulation of muscle contraction | 16/1235 | 126/10880 | 0.355849459711786 | 0.999997914989212 | 0.999997914989212 | MYOCD/RGS2/NPPA/MYL2/TNNI3/TNNI1/SUMO1/NOS1 | 16 | TRUE | FALSE |
| robust_up | BP | GO:0031023 | microtubule organizing center organization | 16/1235 | 126/10880 | 0.355849459711786 | 0.999997914989212 | 0.999997914989212 | BRSK1/TUBE1/ITGB1BP2/KIAA0753/CETN2/GADD45A/R | 16 | FALSE | FALSE |
| robust_up | BP | GO:0035264 | multicellular organism growth | 16/1235 | 126/10880 | 0.355849459711786 | 0.999997914989212 | 0.999997914989212 | EXT1/BBS2/TTC8/CACNA2D2/WDR48/SOD1/HDAC3/MFS | 16 | FALSE | FALSE |
| robust_up | BP | GO:0030031 | cell projection assembly | 51/1235 | 425/10880 | 0.356314839018301 | 0.999997914989212 | 0.999997914989212 | NEK1/BBS10/TTLL1/BBS2/FAM149B1/TTC8/DYNLL1/VD | 51 | FALSE | FALSE |
| robust_up | BP | GO:0051402 | neuron apoptotic process | 28/1235 | 228/10880 | 0.357722280236987 | 0.999997914989212 | 0.999997914989212 | BAX/CCND1/BBS10/SLC25A27/NMNAT1/ADAM8/NOS1/ | 28 | FALSE | FALSE |
| robust_up | BP | GO:1901873 | regulation of post-translational protein modification | 26/1235 | 211/10880 | 0.358167458515922 | 0.999997914989212 | 0.999997914989212 | HMG20A/BEX4/ARRDC3/BEX1/FBXO4/ISG15/COPS7B/M | 26 | FALSE | FALSE |
| robust_up | BP | GO:0002467 | germinal center formation | 2/1235 | 11/10880 | 0.360064957749338 | 0.999997914989212 | 0.999997914989212 | KLHL6/MEF2C | 2 | FALSE | FALSE |
| robust_up | BP | GO:0002475 | antigen processing and presentation via MHC class Ib | 2/1235 | 11/10880 | 0.360064957749338 | 0.999997914989212 | 0.999997914989212 | B2M/HLA-B | 2 | FALSE | FALSE |
| robust_up | BP | GO:0002524 | hypersensitivity | 2/1235 | 11/10880 | 0.360064957749338 | 0.999997914989212 | 0.999997914989212 | EXT1/SPN | 2 | FALSE | FALSE |
| robust_up | BP | GO:0006012 | galactose metabolic process | 2/1235 | 11/10880 | 0.360064957749338 | 0.999997914989212 | 0.999997914989212 | GLB1L/GALE | 2 | FALSE | FALSE |
| robust_up | BP | GO:0006704 | glucocorticoid biosynthetic process | 2/1235 | 11/10880 | 0.360064957749338 | 0.999997914989212 | 0.999997914989212 | CYP11A1/NR3C1 | 2 | FALSE | FALSE |
| robust_up | BP | GO:0007008 | outer mitochondrial membrane organization | 2/1235 | 11/10880 | 0.360064957749338 | 0.999997914989212 | 0.999997914989212 | MTX2/TOMM7 | 2 | FALSE | FALSE |
| robust_up | BP | GO:0007213 | G protein-coupled acetylcholine receptor signaling path | 2/1235 | 11/10880 | 0.360064957749338 | 0.999997914989212 | 0.999997914989212 | CHRM2/AGRN | 2 | FALSE | FALSE |
| robust_up | BP | GO:0007512 | adult heart development | 2/1235 | 11/10880 | 0.360064957749338 | 0.999997914989212 | 0.999997914989212 | MNAT1/HAND2 | 2 | FALSE | FALSE |
| robust_up | BP | GO:0009158 | ribonucleoside monophosphate catabolic process | 2/1235 | 11/10880 | 0.360064957749338 | 0.999997914989212 | 0.999997914989212 | HPRT1/NT5E | 2 | FALSE | FALSE |
| robust_up | BP | GO:0010225 | response to UV-C | 2/1235 | 11/10880 | 0.360064957749338 | 0.999997914989212 | 0.999997914989212 | HMGN1/BAK1 | 2 | FALSE | FALSE |
| robust_up | BP | GO:0021670 | lateral ventricle development | 2/1235 | 11/10880 | 0.360064957749338 | 0.999997914989212 | 0.999997914989212 | DPCD/KDM2B | 2 | FALSE | FALSE |
| robust_up | BP | GO:0030397 | membrane disassembly | 2/1235 | 11/10880 | 0.360064957749338 | 0.999997914989212 | 0.999997914989212 | VRK1/CDC25A | 2 | FALSE | FALSE |
| robust_up | BP | GO:0030497 | fatty acid elongation | 2/1235 | 11/10880 | 0.360064957749338 | 0.999997914989212 | 0.999997914989212 | HSD17B12/HACD4 | 2 | FALSE | FALSE |
| robust_up | BP | GO:0031952 | regulation of protein autophosphorylation | 2/1235 | 11/10880 | 0.360064957749338 | 0.999997914989212 | 0.999997914989212 | EPHA7/MOB1B | 2 | FALSE | FALSE |
| robust_up | BP | GO:0032534 | regulation of microvillus assembly | 2/1235 | 11/10880 | 0.360064957749338 | 0.999997914989212 | 0.999997914989212 | RAPGEF6/FSCN1 | 2 | FALSE | FALSE |

| set | ONTOLOGY | ID | Description | GeneRatio | BgRatio | pvalue | p.adjust | qvalue | geneID | Count | contains_NPPA | contains_NPPB |
|---|---|---|---|---|---|---|---|---|---|---|---|---|
| robust_up | BP | GO:0035641 | locomotory exploration behavior | 2/1235 | 11/10880 | 0.360064957749338 | 0.999997914989212 | 0.999997914989212 | CRBN/PENK | 2 | FALSE | FALSE |
| robust_up | BP | GO:0042448 | progesterone metabolic process | 2/1235 | 11/10880 | 0.360064957749338 | 0.999997914989212 | 0.999997914989212 | SCP2/SRD5A1 | 2 | FALSE | FALSE |
| robust_up | BP | GO:0042755 | eating behavior | 2/1235 | 11/10880 | 0.360064957749338 | 0.999997914989212 | 0.999997914989212 | NAPEPLD/UCHL1 | 2 | FALSE | FALSE |
| robust_up | BP | GO:0042797 | tRNA transcription by RNA polymerase III | 2/1235 | 11/10880 | 0.360064957749338 | 0.999997914989212 | 0.999997914989212 | POLR2L/POLR2F | 2 | FALSE | FALSE |
| robust_up | BP | GO:0042921 | nuclear receptor-mediated glucocorticoid signaling pat | 2/1235 | 11/10880 | 0.360064957749338 | 0.999997914989212 | 0.999997914989212 | CRY2/NR3C1 | 2 | FALSE | FALSE |
| robust_up | BP | GO:0045198 | establishment of epithelial cell apical/basal polarity | 2/1235 | 11/10880 | 0.360064957749338 | 0.999997914989212 | 0.999997914989212 | TTC8/IFT20 | 2 | FALSE | FALSE |
| robust_up | BP | GO:0048012 | hepatocyte growth factor receptor signaling pathway | 2/1235 | 11/10880 | 0.360064957749338 | 0.999997914989212 | 0.999997914989212 | PAK1/STMN1 | 2 | FALSE | FALSE |
| robust_up | BP | GO:0048251 | elastic fiber assembly | 2/1235 | 11/10880 | 0.360064957749338 | 0.999997914989212 | 0.999997914989212 | THSD4/EFEMP2 | 2 | FALSE | FALSE |
| robust_up | BP | GO:0051081 | nuclear membrane disassembly | 2/1235 | 11/10880 | 0.360064957749338 | 0.999997914989212 | 0.999997914989212 | VRK1/CDC25A | 2 | FALSE | FALSE |
| robust_up | BP | GO:0060004 | reflex | 2/1235 | 11/10880 | 0.360064957749338 | 0.999997914989212 | 0.999997914989212 | HPN/SLITRK6 | 2 | FALSE | FALSE |
| robust_up | BP | GO:0070493 | thrombin-activated receptor signaling pathway | 2/1235 | 11/10880 | 0.360064957749338 | 0.999997914989212 | 0.999997914989212 | STMN1/SNCA | 2 | FALSE | FALSE |
| robust_up | BP | GO:0072497 | mesenchymal stem cell differentiation | 2/1235 | 11/10880 | 0.360064957749338 | 0.999997914989212 | 0.999997914989212 | FZD1/NDUFS6 | 2 | FALSE | FALSE |
| robust_up | BP | GO:0097531 | mast cell migration | 2/1235 | 11/10880 | 0.360064957749338 | 0.999997914989212 | 0.999997914989212 | VEGFC/KIT | 2 | FALSE | FALSE |
| robust_up | BP | GO:0106072 | negative regulation of adenylate cyclase-activating G pr | 2/1235 | 11/10880 | 0.360064957749338 | 0.999997914989212 | 0.999997914989212 | ARRDC3/APLP1 | 2 | FALSE | FALSE |
| robust_up | BP | GO:1901844 | regulation of cell communication by electrical coupling i | 2/1235 | 11/10880 | 0.360064957749338 | 0.999997914989212 | 0.999997914989212 | IRX3/TBX5 | 2 | FALSE | FALSE |
| robust_up | BP | GO:1902170 | cellular response to reactive nitrogen species | 2/1235 | 11/10880 | 0.360064957749338 | 0.999997914989212 | 0.999997914989212 | HNRNPD/TRAF2 | 2 | FALSE | FALSE |
| robust_up | BP | GO:1902969 | mitotic DNA replication | 2/1235 | 11/10880 | 0.360064957749338 | 0.999997914989212 | 0.999997914989212 | RECQL5/MCM6 | 2 | FALSE | FALSE |
| robust_up | BP | GO:1904044 | response to aldosterone | 2/1235 | 11/10880 | 0.360064957749338 | 0.999997914989212 | 0.999997914989212 | PTPRC/INHBA | 2 | FALSE | FALSE |
| robust_up | BP | GO:2000035 | regulation of stem cell division | 2/1235 | 11/10880 | 0.360064957749338 | 0.999997914989212 | 0.999997914989212 | SMYD5/NAP1L2 | 2 | FALSE | FALSE |
| robust_up | BP | GO:0034767 | positive regulation of monoatomic ion transmembrane t | 10/1235 | 76/10880 | 0.360124071994677 | 0.999997914989212 | 0.999997914989212 | BAX/NPPA/THY1/CXCL9/NOS1/TOR2A/FXYD1/BAK1/SN | 10 | TRUE | FALSE |
| robust_up | BP | GO:0098656 | monoatomic anion transmembrane transport | 10/1235 | 76/10880 | 0.360124071994677 | 0.999997914989212 | 0.999997914989212 | SLC25A27/VDAC3/CLCN2/GABRE/MFSD8/SLC12A9/FXYD | 10 | FALSE | FALSE |
| robust_up | BP | GO:0018279 | protein N-linked glycosylation via asparagine | 6/1235 | 43/10880 | 0.361565692715541 | 0.999997914989212 | 0.999997914989212 | DPM1/OST4/TUSC3/ALG14/NUDT14/ALG6 | 6 | FALSE | FALSE |
| robust_up | BP | GO:0048662 | negative regulation of smooth muscle cell proliferation | 6/1235 | 43/10880 | 0.361565692715541 | 0.999997914989212 | 0.999997914989212 | MYOCD/APLN/RBM10/EFEMP2/MEF2C/OGN | 6 | FALSE | FALSE |
| robust_up | BP | GO:1903706 | regulation of hemopoiesis | 34/1235 | 280/10880 | 0.363775014612237 | 0.999997914989212 | 0.999997914989212 | MTURN/IL34/HMGB3/MEAF6/TCF7/PRDM1/ISG15/ADA | 34 | FALSE | FALSE |
| robust_up | BP | GO:0046785 | microtubule polymerization | 12/1235 | 93/10880 | 0.364246061909113 | 0.999997914989212 | 0.999997914989212 | MZT1/LRRC49/TTLL1/SLAIN1/MAPRE3/PAK1/STMN1/EM | 12 | FALSE | FALSE |
| robust_up | BP | GO:0007215 | glutamate receptor signaling pathway | 5/1235 | 35/10880 | 0.365251898703103 | 0.999997914989212 | 0.999997914989212 | FRRS1L/GRM1/HOMER2/IFNGR2/MEF2C | 5 | FALSE | FALSE |
| robust_up | BP | GO:0007631 | feeding behavior | 5/1235 | 35/10880 | 0.365251898703103 | 0.999997914989212 | 0.999997914989212 | APLN/NAPEPLD/UCHL1/HAND2/CFAP20 | 5 | FALSE | FALSE |
| robust_up | BP | GO:0009126 | purine nucleoside monophosphate metabolic process | 5/1235 | 35/10880 | 0.365251898703103 | 0.999997914989212 | 0.999997914989212 | HPRT1/DNPH1/DLG2/GUK1/NT5E | 5 | FALSE | FALSE |
| robust_up | BP | GO:0045620 | negative regulation of lymphocyte differentiation | 5/1235 | 35/10880 | 0.365251898703103 | 0.999997914989212 | 0.999997914989212 | HMGB3/MDK/INHBA/CD74/LGALS1 | 5 | FALSE | FALSE |
| robust_up | BP | GO:0050829 | defense response to Gram-negative bacterium | 5/1235 | 35/10880 | 0.365251898703103 | 0.999997914989212 | 0.999997914989212 | GSDMB/B2M/HMGB2/TFEB/NOD1 | 5 | FALSE | FALSE |
| robust_up | BP | GO:0060042 | retina morphogenesis in camera-type eye | 5/1235 | 35/10880 | 0.365251898703103 | 0.999997914989212 | 0.999997914989212 | IRX5/BBS10/THY1/TTC8/PRDM1 | 5 | FALSE | FALSE |
| robust_up | BP | GO:1902686 | mitochondrial outer membrane permeabilization involve | 5/1235 | 35/10880 | 0.365251898703103 | 0.999997914989212 | 0.999997914989212 | BAX/IER3/ZNF205/MPV17L/BAK1 | 5 | FALSE | FALSE |
| robust_up | BP | GO:0007200 | phospholipase C-activating G protein-coupled receptor s | 9/1235 | 68/10880 | 0.365476966834274 | 0.999997914989212 | 0.999997914989212 | RGS2/GRM1/BICD1/DGKE/GNA14/ESR1/GPR27/PLCB2/ | 9 | FALSE | FALSE |
| robust_up | BP | GO:0006270 | DNA replication initiation | 4/1235 | 27/10880 | 0.367903466495594 | 0.999997914989212 | 0.999997914989212 | ORC2/ORC6/ORC3/MCM6 | 4 | FALSE | FALSE |
| robust_up | BP | GO:0007606 | sensory perception of chemical stimulus | 4/1235 | 27/10880 | 0.367903466495594 | 0.999997914989212 | 0.999997914989212 | TTC8/B2M/FZD2/PLCB2 | 4 | FALSE | FALSE |
| robust_up | BP | GO:0010453 | regulation of cell fate commitment | 4/1235 | 27/10880 | 0.367903466495594 | 0.999997914989212 | 0.999997914989212 | MTA3/FZD7/MTA1/LGALS1 | 4 | FALSE | FALSE |
| robust_up | BP | GO:0034067 | protein localization to Golgi apparatus | 4/1235 | 27/10880 | 0.367903466495594 | 0.999997914989212 | 0.999997914989212 | SORL1/ARL1/IFT20/COG7 | 4 | FALSE | FALSE |
| robust_up | BP | GO:0001516 | prostaglandin biosynthetic process | 3/1235 | 19/10880 | 0.367982829300966 | 0.999997914989212 | 0.999997914989212 | PTGDS/CTHRC1/CD74 | 3 | FALSE | FALSE |
| robust_up | BP | GO:0002396 | MHC protein complex assembly | 3/1235 | 19/10880 | 0.367982829300966 | 0.999997914989212 | 0.999997914989212 | B2M/HLA-DMB/HLA-DOA | 3 | FALSE | FALSE |
| robust_up | BP | GO:0002501 | peptide antigen assembly with MHC protein complex | 3/1235 | 19/10880 | 0.367982829300966 | 0.999997914989212 | 0.999997914989212 | B2M/HLA-DMB/HLA-DOA | 3 | FALSE | FALSE |
| robust_up | BP | GO:0002920 | regulation of humoral immune response | 3/1235 | 19/10880 | 0.367982829300966 | 0.999997914989212 | 0.999997914989212 | PTPRC/C1QBP/CLU | 3 | FALSE | FALSE |
| robust_up | BP | GO:0009129 | pyrimidine nucleoside monophosphate metabolic proces | 3/1235 | 19/10880 | 0.367982829300966 | 0.999997914989212 | 0.999997914989212 | TYMP/NT5M/DHODH | 3 | FALSE | FALSE |
| robust_up | BP | GO:0009147 | pyrimidine nucleoside triphosphate metabolic process | 3/1235 | 19/10880 | 0.367982829300966 | 0.999997914989212 | 0.999997914989212 | CMPK2/DCTPP1/NME5 | 3 | FALSE | FALSE |
| robust_up | BP | GO:0010092 | specification of animal organ identity | 3/1235 | 19/10880 | 0.367982829300966 | 0.999997914989212 | 0.999997914989212 | EXT1/FGF1/MEF2C | 3 | FALSE | FALSE |
| robust_up | BP | GO:0019883 | antigen processing and presentation of endogenous anti | 3/1235 | 19/10880 | 0.367982829300966 | 0.999997914989212 | 0.999997914989212 | B2M/HLA-B/CD74 | 3 | FALSE | FALSE |
| robust_up | BP | GO:0030220 | platelet formation | 3/1235 | 19/10880 | 0.367982829300966 | 0.999997914989212 | 0.999997914989212 | CIB1/MEF2C/CASP9 | 3 | FALSE | FALSE |
| robust_up | BP | GO:0044058 | regulation of digestive system process | 3/1235 | 19/10880 | 0.367982829300966 | 0.999997914989212 | 0.999997914989212 | APOA1/EPB41/TYMP | 3 | FALSE | FALSE |
| robust_up | BP | GO:0048730 | epidermis morphogenesis | 3/1235 | 19/10880 | 0.367982829300966 | 0.999997914989212 | 0.999997914989212 | EXT1/TMEM79/GORAB | 3 | FALSE | FALSE |
| robust_up | BP | GO:0060045 | positive regulation of cardiac muscle cell proliferation | 3/1235 | 19/10880 | 0.367982829300966 | 0.999997914989212 | 0.999997914989212 | MEF2C/TBX5/CCNB1 | 3 | FALSE | FALSE |
| robust_up | BP | GO:0060117 | auditory receptor cell development | 3/1235 | 19/10880 | 0.367982829300966 | 0.999997914989212 | 0.999997914989212 | SOD1/SLITRK6/ELMOD3 | 3 | FALSE | FALSE |
| robust_up | BP | GO:0060561 | apoptotic process involved in morphogenesis | 3/1235 | 19/10880 | 0.367982829300966 | 0.999997914989212 | 0.999997914989212 | BAX/HAND2/BAK1 | 3 | FALSE | FALSE |
| robust_up | BP | GO:0071542 | dopaminergic neuron differentiation | 3/1235 | 19/10880 | 0.367982829300966 | 0.999997914989212 | 0.999997914989212 | HPRT1/FZD1/CDNF | 3 | FALSE | FALSE |
| robust_up | BP | GO:0071624 | positive regulation of granulocyte chemotaxis | 3/1235 | 19/10880 | 0.367982829300966 | 0.999997914989212 | 0.999997914989212 | C1QBP/MDK/CD74 | 3 | FALSE | FALSE |
| robust_up | BP | GO:0072576 | liver morphogenesis | 3/1235 | 19/10880 | 0.367982829300966 | 0.999997914989212 | 0.999997914989212 | HPN/MDK/PTN | 3 | FALSE | FALSE |
| robust_up | BP | GO:0090083 | regulation of inclusion body assembly | 3/1235 | 19/10880 | 0.367982829300966 | 0.999997914989212 | 0.999997914989212 | SORL1/CLU/DNAJB2 | 3 | FALSE | FALSE |
| robust_up | BP | GO:0099560 | synaptic membrane adhesion | 3/1235 | 19/10880 | 0.367982829300966 | 0.999997914989212 | 0.999997914989212 | IL1RAP/TENM4/PCDH17 | 3 | FALSE | FALSE |
| robust_up | BP | GO:0120255 | olefinic compound biosynthetic process | 3/1235 | 19/10880 | 0.367982829300966 | 0.999997914989212 | 0.999997914989212 | CLCN2/INHBA/SCP2 | 3 | FALSE | FALSE |
| robust_up | BP | GO:1903779 | regulation of cardiac conduction | 3/1235 | 19/10880 | 0.367982829300966 | 0.999997914989212 | 0.999997914989212 | TNNI3K/TBX5/ATP2A3 | 3 | FALSE | FALSE |
| robust_up | BP | GO:1905145 | cellular response to acetylcholine | 3/1235 | 19/10880 | 0.367982829300966 | 0.999997914989212 | 0.999997914989212 | LY6E/CHRM2/AGRN | 3 | FALSE | FALSE |
| robust_up | BP | GO:0006352 | DNA-templated transcription initiation | 24/1235 | 195/10880 | 0.368273309149109 | 0.999997914989212 | 0.999997914989212 | MYOCD/MED11/MNAT1/GTF2E1/ESR1/SIRT7/TFB1M/GT | 24 | FALSE | FALSE |
| robust_up | BP | GO:0018193 | peptidyl-amino acid modification | 38/1235 | 315/10880 | 0.369207247628604 | 0.999997914989212 | 0.999997914989212 | HMG20A/UNC119/APOA1/BRSK1/TTLL1/CTF1/CEP41/Q | 38 | FALSE | FALSE |
| robust_up | BP | GO:0007368 | determination of left/right symmetry | 11/1235 | 85/10880 | 0.369957189457543 | 0.999997914989212 | 0.999997914989212 | DPCD/DYNC2LI1/CCDC40/MKS1/ACVR2A/RTTN/DAND5/ | 11 | FALSE | FALSE |

| set | ONTOLOGY | ID | Description | GeneRatio | BgRatio | pvalue | p.adjust | qvalue | geneID | Count | contains_NPPA | contains_NPPB |
|---|---|---|---|---|---|---|---|---|---|---|---|---|
| robust_up | BP | GO:0009060 | aerobic respiration | 29/1235 | 238/10880 | 0.370845630904812 | 0.999997914989212 | 0.999997914989212 | COX7A2L/NDUFB8/NDUFV3/XPO4/PFKL/COX8A/GHITM | 29 | FALSE | FALSE |
| robust_up | BP | GO:0048477 | oogenesis | 8/1235 | 60/10880 | 0.371033668714707 | 0.999997914989212 | 0.999997914989212 | PAQR7/MDK/RAB24/SHB/PTN/MCMDC2/PABPC1L/CCN | 8 | FALSE | FALSE |
| robust_up | BP | GO:0071805 | potassium ion transmembrane transport | 13/1235 | 102/10880 | 0.372486958045485 | 0.999997914989212 | 0.999997914989212 | NPPA/HPN/SUMO1/GHITM/SLC9A5/RGS4/KCNA4/KCNK | 13 | TRUE | FALSE |
| robust_up | BP | GO:0006399 | tRNA metabolic process | 21/1235 | 170/10880 | 0.374167257409828 | 0.999997914989212 | 0.999997914989212 | SEPSECS/TRUB1/PARS2/DUS2/GTPBP3/POLR2L/DUS4L/ | 21 | FALSE | FALSE |
| robust_up | BP | GO:0071478 | cellular response to radiation | 17/1235 | 136/10880 | 0.374417030736117 | 0.999997914989212 | 0.999997914989212 | BAX/SWI5/MME/FBXO4/RHNO1/XPC/CCND2/GADD45A/ | 17 | FALSE | FALSE |
| robust_up | BP | GO:0042476 | odontogenesis | 10/1235 | 77/10880 | 0.37595939947227 | 0.999997914989212 | 0.999997914989212 | BAX/TUFT1/ASPN/ACVR2A/WLS/CNNM4/INHBA/HAND2 | 10 | FALSE | FALSE |
| robust_up | BP | GO:0060996 | dendritic spine development | 10/1235 | 77/10880 | 0.37595939947227 | 0.999997914989212 | 0.999997914989212 | CAMK2B/MAPRE3/SLC30A1/KIF1A/SRCIN1/CAMK2A/AR | 10 | FALSE | FALSE |
| robust_up | BP | GO:0003229 | ventricular cardiac muscle tissue development | 7/1235 | 52/10880 | 0.376797386112503 | 0.999997914989212 | 0.999997914989212 | MYL2/TNNI3/TNNI1/IRX3/PTCD2/TBX5/COL14A1 | 7 | FALSE | FALSE |
| robust_up | BP | GO:0042246 | tissue regeneration | 7/1235 | 52/10880 | 0.376797386112503 | 0.999997914989212 | 0.999997914989212 | PTGFRN/TMEM182/MDK/PTN/FZD7/CCNB1/HDGFL2 | 7 | FALSE | FALSE |
| robust_up | BP | GO:0060047 | heart contraction | 24/1235 | 196/10880 | 0.378184937855155 | 0.999997914989212 | 0.999997914989212 | SCN2B/EXT1/RGS2/NPPA/IRX5/MYL2/TNNI3/TNNI1/SU | 24 | TRUE | FALSE |
| robust_up | BP | GO:0070665 | positive regulation of leukocyte proliferation | 12/1235 | 94/10880 | 0.378583506659998 | 0.999997914989212 | 0.999997914989212 | IL34/TNFRSF4/SPN/PTPRC/CCDC88B/CSF2RB/HLA-DMB | 12 | FALSE | FALSE |
| robust_up | BP | GO:0034101 | erythrocyte homeostasis | 16/1235 | 128/10880 | 0.380353859057166 | 0.999997914989212 | 0.999997914989212 | FECH/TMEM14C/ISG15/INPP5D/ANKRD54/IKZF1/LYAR | 16 | FALSE | FALSE |
| robust_up | BP | GO:0022411 | cellular component disassembly | 45/1235 | 377/10880 | 0.382046015563949 | 0.999997914989212 | 0.999997914989212 | SEMA5A/VRK1/BAX/LRRC49/TTLL1/HPN/GFM2/NMNAT | 45 | FALSE | FALSE |
| robust_up | BP | GO:0072332 | intrinsic apoptotic signaling pathway by p53 class media | 9/1235 | 69/10880 | 0.38229575094388 | 0.999997914989212 | 0.999997914989212 | BAX/EDA2R/RPS27L/ARMC10/MSH2/BBC3/CASP6/CD74 | 9 | FALSE | FALSE |
| robust_up | BP | GO:0007080 | mitotic metaphase chromosome alignment | 6/1235 | 44/10880 | 0.382753859677888 | 0.999997914989212 | 0.999997914989212 | SKA2/EML4/KIF22/CDC23/BOD1/CCNB1 | 6 | FALSE | FALSE |
| robust_up | BP | GO:0019730 | antimicrobial humoral response | 6/1235 | 44/10880 | 0.382753859677888 | 0.999997914989212 | 0.999997914989212 | CXCL9/HMGN2/GAPDH/B2M/POMC/TOR2A | 6 | FALSE | FALSE |
| robust_up | BP | GO:0030514 | negative regulation of BMP signaling pathway | 6/1235 | 44/10880 | 0.382753859677888 | 0.999997914989212 | 0.999997914989212 | SORL1/FZD1/HTRA1/DAND5/PRMT1/UBE2D1 | 6 | FALSE | FALSE |
| robust_up | BP | GO:0044818 | mitotic G2/M transition checkpoint | 6/1235 | 44/10880 | 0.382753859677888 | 0.999997914989212 | 0.999997914989212 | BRSK1/IER3/SYF2/CDK5RAP3/INTS3/BABAM1 | 6 | FALSE | FALSE |
| robust_up | BP | GO:0072348 | sulfur compound transport | 6/1235 | 44/10880 | 0.382753859677888 | 0.999997914989212 | 0.999997914989212 | SLC6A13/SLC43A2/ABCG2/SLC22A4/SLC26A6/SLC25A16 | 6 | FALSE | FALSE |
| robust_up | BP | GO:0072331 | signal transduction by p53 class mediator | 19/1235 | 154/10880 | 0.385715596219686 | 0.999997914989212 | 0.999997914989212 | BAX/EDA2R/RPS27L/CRADD/ARMC10/SESN2/PSMD10/C | 19 | FALSE | FALSE |
| robust_up | BP | GO:2000241 | regulation of reproductive process | 13/1235 | 103/10880 | 0.38624867113577 | 0.999997914989212 | 0.999997914989212 | BAX/CDC25A/ESR1/C1QBP/SOD1/CDC23/PTGDS/SHB/IN | 13 | FALSE | FALSE |
| robust_up | BP | GO:0006813 | potassium ion transport | 15/1235 | 120/10880 | 0.386579969933974 | 0.999997914989212 | 0.999997914989212 | NPPA/HPN/SUMO1/NOS1/GHITM/SLC9A5/RGS4/KCNA4 | 15 | TRUE | FALSE |
| robust_up | BP | GO:0015804 | neutral amino acid transport | 5/1235 | 36/10880 | 0.388843499764002 | 0.999997914989212 | 0.999997914989212 | RGS2/RGS4/SLC43A2/SERINC5/SLC38A6 | 5 | FALSE | FALSE |
| robust_up | BP | GO:0019884 | antigen processing and presentation of exogenous antig | 5/1235 | 36/10880 | 0.388843499764002 | 0.999997914989212 | 0.999997914989212 | B2M/HLA-DMB/LGMN/CD74/HLA-DOA | 5 | FALSE | FALSE |
| robust_up | BP | GO:0045197 | establishment or maintenance of epithelial cell apical/ba | 5/1235 | 36/10880 | 0.388843499764002 | 0.999997914989212 | 0.999997914989212 | TTC8/DLG2/PARD6G/IFT20/PATJ | 5 | FALSE | FALSE |
| robust_up | BP | GO:1902175 | regulation of oxidative stress-induced intrinsic apoptoti | 5/1235 | 36/10880 | 0.388843499764002 | 0.999997914989212 | 0.999997914989212 | HSPB1/FZD1/SOD1/NOL3/NME5 | 5 | FALSE | FALSE |
| robust_up | BP | GO:0010948 | negative regulation of cell cycle process | 27/1235 | 223/10880 | 0.390602888502749 | 0.999997914989212 | 0.999997914989212 | CCND1/BRSK1/TOM1L2/FBXO4/RPS27L/PRMT2/DACT1/ | 27 | FALSE | FALSE |
| robust_up | BP | GO:0016042 | lipid catabolic process | 27/1235 | 223/10880 | 0.390602888502749 | 0.999997914989212 | 0.999997914989212 | GPCPD1/PAFAH2/SORL1/TYSND1/EHHADH/ACADM/CRA | 27 | FALSE | FALSE |
| robust_up | BP | GO:0010970 | transport along microtubule | 18/1235 | 146/10880 | 0.391867222615878 | 0.999997914989212 | 0.999997914989212 | KIF13A/HSPB1/BICD1/DYNLL1/AP3M2/BLOC1S5/IFT22/D | 18 | FALSE | FALSE |
| robust_up | BP | GO:0033574 | response to testosterone | 4/1235 | 28/10880 | 0.394880222309707 | 0.999997914989212 | 0.999997914989212 | PSPH/GNRH1/MTAP/SRD5A1 | 4 | FALSE | FALSE |
| robust_up | BP | GO:0034121 | regulation of toll-like receptor signaling pathway | 4/1235 | 28/10880 | 0.394880222309707 | 0.999997914989212 | 0.999997914989212 | ESR1/IRF7/SARM1/LRRC14 | 4 | FALSE | FALSE |
| robust_up | BP | GO:0042220 | response to cocaine | 4/1235 | 28/10880 | 0.394880222309707 | 0.999997914989212 | 0.999997914989212 | HOMER2/MAPRE3/RGS4/SNCA | 4 | FALSE | FALSE |
| robust_up | BP | GO:0046676 | negative regulation of insulin secretion | 4/1235 | 28/10880 | 0.394880222309707 | 0.999997914989212 | 0.999997914989212 | VSNL1/PFKL/SIRT4/PSMD9 | 4 | FALSE | FALSE |
| robust_up | BP | GO:0050982 | detection of mechanical stimulus | 4/1235 | 28/10880 | 0.394880222309707 | 0.999997914989212 | 0.999997914989212 | HPN/PKD1L2/KIT/ITGA2 | 4 | FALSE | FALSE |
| robust_up | BP | GO:0070841 | inclusion body assembly | 4/1235 | 28/10880 | 0.394880222309707 | 0.999997914989212 | 0.999997914989212 | SORL1/CLU/MFSD8/DNAJB2 | 4 | FALSE | FALSE |
| robust_up | BP | GO:1902176 | negative regulation of oxidative stress-induced intrinsic | 4/1235 | 28/10880 | 0.394880222309707 | 0.999997914989212 | 0.999997914989212 | HSPB1/FZD1/NOL3/NME5 | 4 | FALSE | FALSE |
| robust_up | BP | GO:1904894 | positive regulation of receptor signaling pathway via ST | 4/1235 | 28/10880 | 0.394880222309707 | 0.999997914989212 | 0.999997914989212 | OCIAD1/WDR48/CAMK2A/KIT | 4 | FALSE | FALSE |
| robust_up | BP | GO:0002449 | lymphocyte mediated immunity | 21/1235 | 172/10880 | 0.395529908660637 | 0.999997914989212 | 0.999997914989212 | UNG/HPRT1/SPN/PARP3/INPP5D/PTPRC/C1QBP/B2M/C | 21 | FALSE | FALSE |
| robust_up | BP | GO:0046474 | glycerophospholipid biosynthetic process | 21/1235 | 172/10880 | 0.395529908660637 | 0.999997914989212 | 0.999997914989212 | APOA1/DPM1/BPNT1/EFR3A/SLC44A3/DGKE/INPP5D/PI | 21 | FALSE | FALSE |
| robust_up | BP | GO:0008543 | fibroblast growth factor receptor signaling pathway | 7/1235 | 53/10880 | 0.39620646803666 | 0.999997914989212 | 0.999997914989212 | EXT1/SMOC2/APLN/FGF1/FGFR3/IFT80/FIBP | 7 | FALSE | FALSE |
| robust_up | BP | GO:0031341 | regulation of cell killing | 7/1235 | 53/10880 | 0.39620646803666 | 0.999997914989212 | 0.999997914989212 | INPP5D/PTPRC/B2M/CLU/POMC/HLA-B/KLRD1 | 7 | FALSE | FALSE |
| robust_up | BP | GO:0045619 | regulation of lymphocyte differentiation | 17/1235 | 138/10880 | 0.39830746874761 | 0.999997914989212 | 0.999997914989212 | HMGB3/TCF7/PRDM1/ADAM8/INPP5D/PTPRC/MDK/SO | 17 | FALSE | FALSE |
| robust_up | BP | GO:0002822 | regulation of adaptive immune response based on soma | 15/1235 | 121/10880 | 0.399372087335418 | 0.999997914989212 | 0.999997914989212 | SPN/PARP3/PTPRC/B2M/KMT5C/MSH2/PMS2/RSAD2/T | 15 | FALSE | FALSE |
| robust_up | BP | GO:0030534 | adult behavior | 11/1235 | 87/10880 | 0.40013534690347 | 0.999997914989212 | 0.999997914989212 | BBS2/RNF170/HOMER2/ATXN1/MAPRE3/UCHL1/CCND2 | 11 | FALSE | FALSE |
| robust_up | BP | GO:0120254 | olefinic compound metabolic process | 11/1235 | 87/10880 | 0.40013534690347 | 0.999997914989212 | 0.999997914989212 | EHHADH/CLCN2/PNPLA4/CYP11A1/ACAA1/MGST3/INHB | 11 | FALSE | FALSE |
| robust_up | BP | GO:0001779 | natural killer cell differentiation | 3/1235 | 20/10880 | 0.400265002822591 | 0.999997914989212 | 0.999997914989212 | RABL3/PRDM1/PTPRC | 3 | FALSE | FALSE |
| robust_up | BP | GO:0002673 | regulation of acute inflammatory response | 3/1235 | 20/10880 | 0.400265002822591 | 0.999997914989212 | 0.999997914989212 | SPN/ADAM8/RHBDD3 | 3 | FALSE | FALSE |
| robust_up | BP | GO:0006390 | mitochondrial transcription | 3/1235 | 20/10880 | 0.400265002822591 | 0.999997914989212 | 0.999997914989212 | TFB1M/MTERF1/CHCHD10 | 3 | FALSE | FALSE |
| robust_up | BP | GO:0006743 | ubiquinone metabolic process | 3/1235 | 20/10880 | 0.400265002822591 | 0.999997914989212 | 0.999997914989212 | RTN4IP1/COQ8B/COQ4 | 3 | FALSE | FALSE |
| robust_up | BP | GO:0009595 | detection of biotic stimulus | 3/1235 | 20/10880 | 0.400265002822591 | 0.999997914989212 | 0.999997914989212 | PAK1/HLA-B/NOD1 | 3 | FALSE | FALSE |
| robust_up | BP | GO:0010526 | transposable element silencing | 3/1235 | 20/10880 | 0.400265002822591 | 0.999997914989212 | 0.999997914989212 | SMYD5/SIRT7/MAEL | 3 | FALSE | FALSE |
| robust_up | BP | GO:0031646 | positive regulation of nervous system process | 3/1235 | 20/10880 | 0.400265002822591 | 0.999997914989212 | 0.999997914989212 | TENM4/ITGAX/ITGA2 | 3 | FALSE | FALSE |
| robust_up | BP | GO:0032107 | regulation of response to nutrient levels | 3/1235 | 20/10880 | 0.400265002822591 | 0.999997914989212 | 0.999997914989212 | BAX/BBS2/NENF | 3 | FALSE | FALSE |
| robust_up | BP | GO:0032197 | retrotransposition | 3/1235 | 20/10880 | 0.400265002822591 | 0.999997914989212 | 0.999997914989212 | SMYD5/SIRT7/MAEL | 3 | FALSE | FALSE |
| robust_up | BP | GO:0036498 | IRE1-mediated unfolded protein response | 3/1235 | 20/10880 | 0.400265002822591 | 0.999997914989212 | 0.999997914989212 | BAX/BAK1/BBC3 | 3 | FALSE | FALSE |
| robust_up | BP | GO:0040018 | positive regulation of multicellular organism growth | 3/1235 | 20/10880 | 0.400265002822591 | 0.999997914989212 | 0.999997914989212 | BBS2/FOXS1/GPAM | 3 | FALSE | FALSE |
| robust_up | BP | GO:0048169 | regulation of long-term neuronal synaptic plasticity | 3/1235 | 20/10880 | 0.400265002822591 | 0.999997914989212 | 0.999997914989212 | CAMK2B/KIT/SNCA | 3 | FALSE | FALSE |
| robust_up | BP | GO:0048799 | animal organ maturation | 3/1235 | 20/10880 | 0.400265002822591 | 0.999997914989212 | 0.999997914989212 | EXT1/FGFR3/IFT80 | 3 | FALSE | FALSE |
| robust_up | BP | GO:0062009 | secondary palate development | 3/1235 | 20/10880 | 0.400265002822591 | 0.999997914989212 | 0.999997914989212 | FZD1/FZD2/ITGB6 | 3 | FALSE | FALSE |
| robust_up | BP | GO:0090050 | positive regulation of cell migration involved in sproutin | 3/1235 | 20/10880 | 0.400265002822591 | 0.999997914989212 | 0.999997914989212 | HDAC9/CIB1/PLK2 | 3 | FALSE | FALSE |
| robust_up | BP | GO:0160240 | RNA polymerase II transcription initiation surveillance | 3/1235 | 20/10880 | 0.400265002822591 | 0.999997914989212 | 0.999997914989212 | INTS3/RBX1/INTS9 | 3 | FALSE | FALSE |
| robust_up | BP | GO:1905606 | regulation of presynapse assembly | 3/1235 | 20/10880 | 0.400265002822591 | 0.999997914989212 | 0.999997914989212 | IL1RAP/FZD1/SNCA | 3 | FALSE | FALSE |

| set | ONTOLOGY | ID | Description | GeneRatio | BgRatio | pvalue | p.adjust | qvalue | geneID | Count | contains_NPPA | contains_NPPB |
|---|---|---|---|---|---|---|---|---|---|---|---|---|
| robust_up | BP | GO:0002029 | desensitization of G protein-coupled receptor signaling | 2/1235 | 12/10880 | 0.40257180463854 | 0.999997914989212 | 0.999997914989212 | APLN/UBQLN2 | 2 | FALSE | FALSE |
| robust_up | BP | GO:0002756 | MyD88-independent toll-like receptor signaling pathway | 2/1235 | 12/10880 | 0.40257180463854 | 0.999997914989212 | 0.999997914989212 | IRF7/SARM1 | 2 | FALSE | FALSE |
| robust_up | BP | GO:0006002 | fructose 6-phosphate metabolic process | 2/1235 | 12/10880 | 0.40257180463854 | 0.999997914989212 | 0.999997914989212 | PFKL/MPI | 2 | FALSE | FALSE |
| robust_up | BP | GO:0007602 | phototransduction | 2/1235 | 12/10880 | 0.40257180463854 | 0.999997914989212 | 0.999997914989212 | UNC119/PLEKHB1 | 2 | FALSE | FALSE |
| robust_up | BP | GO:0009304 | tRNA transcription | 2/1235 | 12/10880 | 0.40257180463854 | 0.999997914989212 | 0.999997914989212 | POLR2L/POLR2F | 2 | FALSE | FALSE |
| robust_up | BP | GO:0009954 | proximal/distal pattern formation | 2/1235 | 12/10880 | 0.40257180463854 | 0.999997914989212 | 0.999997914989212 | IRX3/CYP26B1 | 2 | FALSE | FALSE |
| robust_up | BP | GO:0010002 | cardioblast differentiation | 2/1235 | 12/10880 | 0.40257180463854 | 0.999997914989212 | 0.999997914989212 | MYOCD/TBX5 | 2 | FALSE | FALSE |
| robust_up | BP | GO:0010642 | negative regulation of platelet-derived growth factor re | 2/1235 | 12/10880 | 0.40257180463854 | 0.999997914989212 | 0.999997914989212 | MYOCD/SNCA | 2 | FALSE | FALSE |
| robust_up | BP | GO:0010832 | negative regulation of myotube differentiation | 2/1235 | 12/10880 | 0.40257180463854 | 0.999997914989212 | 0.999997914989212 | MYOCD/BHLHE41 | 2 | FALSE | FALSE |
| robust_up | BP | GO:0016264 | gap junction assembly | 2/1235 | 12/10880 | 0.40257180463854 | 0.999997914989212 | 0.999997914989212 | IRX3/TBX5 | 2 | FALSE | FALSE |
| robust_up | BP | GO:0018022 | peptidyl-lysine methylation | 2/1235 | 12/10880 | 0.40257180463854 | 0.999997914989212 | 0.999997914989212 | METTL18/EEF1AKMT2 | 2 | FALSE | FALSE |
| robust_up | BP | GO:0021692 | cerebellar Purkinje cell layer morphogenesis | 2/1235 | 12/10880 | 0.40257180463854 | 0.999997914989212 | 0.999997914989212 | TTLL1/COQ8B | 2 | FALSE | FALSE |
| robust_up | BP | GO:0022401 | negative adaptation of signaling pathway | 2/1235 | 12/10880 | 0.40257180463854 | 0.999997914989212 | 0.999997914989212 | APLN/UBQLN2 | 2 | FALSE | FALSE |
| robust_up | BP | GO:0023058 | adaptation of signaling pathway | 2/1235 | 12/10880 | 0.40257180463854 | 0.999997914989212 | 0.999997914989212 | APLN/UBQLN2 | 2 | FALSE | FALSE |
| robust_up | BP | GO:0030449 | regulation of complement activation | 2/1235 | 12/10880 | 0.40257180463854 | 0.999997914989212 | 0.999997914989212 | C1QBP/CLU | 2 | FALSE | FALSE |
| robust_up | BP | GO:0030728 | ovulation | 2/1235 | 12/10880 | 0.40257180463854 | 0.999997914989212 | 0.999997914989212 | GAS2/INHBA | 2 | FALSE | FALSE |
| robust_up | BP | GO:0031958 | nuclear receptor-mediated corticosteroid signaling pat | 2/1235 | 12/10880 | 0.40257180463854 | 0.999997914989212 | 0.999997914989212 | CRY2/NR3C1 | 2 | FALSE | FALSE |
| robust_up | BP | GO:0032780 | negative regulation of ATP-dependent activity | 2/1235 | 12/10880 | 0.40257180463854 | 0.999997914989212 | 0.999997914989212 | TNNI3/PAM16 | 2 | FALSE | FALSE |
| robust_up | BP | GO:0033151 | V(D)J recombination | 2/1235 | 12/10880 | 0.40257180463854 | 0.999997914989212 | 0.999997914989212 | HMGB2/TCF3 | 2 | FALSE | FALSE |
| robust_up | BP | GO:0033599 | regulation of mammary gland epithelial cell proliferation | 2/1235 | 12/10880 | 0.40257180463854 | 0.999997914989212 | 0.999997914989212 | BAX/CCND1 | 2 | FALSE | FALSE |
| robust_up | BP | GO:0035930 | corticosteroid hormone secretion | 2/1235 | 12/10880 | 0.40257180463854 | 0.999997914989212 | 0.999997914989212 | POMC/CRY2 | 2 | FALSE | FALSE |
| robust_up | BP | GO:0042053 | regulation of dopamine metabolic process | 2/1235 | 12/10880 | 0.40257180463854 | 0.999997914989212 | 0.999997914989212 | HPRT1/SNCA | 2 | FALSE | FALSE |
| robust_up | BP | GO:0042403 | thyroid hormone metabolic process | 2/1235 | 12/10880 | 0.40257180463854 | 0.999997914989212 | 0.999997914989212 | HPN/DIO2 | 2 | FALSE | FALSE |
| robust_up | BP | GO:0042762 | regulation of sulfur metabolic process | 2/1235 | 12/10880 | 0.40257180463854 | 0.999997914989212 | 0.999997914989212 | SIRT4/SNCA | 2 | FALSE | FALSE |
| robust_up | BP | GO:0043335 | protein unfolding | 2/1235 | 12/10880 | 0.40257180463854 | 0.999997914989212 | 0.999997914989212 | PEX1/PEX12 | 2 | FALSE | FALSE |
| robust_up | BP | GO:0043518 | negative regulation of DNA damage response, signal tran | 2/1235 | 12/10880 | 0.40257180463854 | 0.999997914989212 | 0.999997914989212 | PSMD10/CD74 | 2 | FALSE | FALSE |
| robust_up | BP | GO:0045651 | positive regulation of macrophage differentiation | 2/1235 | 12/10880 | 0.40257180463854 | 0.999997914989212 | 0.999997914989212 | IL34/CASP8 | 2 | FALSE | FALSE |
| robust_up | BP | GO:0045906 | negative regulation of vasoconstriction | 2/1235 | 12/10880 | 0.40257180463854 | 0.999997914989212 | 0.999997914989212 | ITGA4/APLN | 2 | FALSE | FALSE |
| robust_up | BP | GO:0046322 | negative regulation of fatty acid oxidation | 2/1235 | 12/10880 | 0.40257180463854 | 0.999997914989212 | 0.999997914989212 | FMO4/SIRT4 | 2 | FALSE | FALSE |
| robust_up | BP | GO:0051290 | protein heterotetramerization | 2/1235 | 12/10880 | 0.40257180463854 | 0.999997914989212 | 0.999997914989212 | HSD17B8/CBR4 | 2 | FALSE | FALSE |
| robust_up | BP | GO:0060749 | mammary gland alveolus development | 2/1235 | 12/10880 | 0.40257180463854 | 0.999997914989212 | 0.999997914989212 | CCND1/ESR1 | 2 | FALSE | FALSE |
| robust_up | BP | GO:0061377 | mammary gland lobule development | 2/1235 | 12/10880 | 0.40257180463854 | 0.999997914989212 | 0.999997914989212 | CCND1/ESR1 | 2 | FALSE | FALSE |
| robust_up | BP | GO:0070166 | enamel mineralization | 2/1235 | 12/10880 | 0.40257180463854 | 0.999997914989212 | 0.999997914989212 | CNNM4/ITGB6 | 2 | FALSE | FALSE |
| robust_up | BP | GO:0070243 | regulation of thymocyte apoptotic process | 2/1235 | 12/10880 | 0.40257180463854 | 0.999997914989212 | 0.999997914989212 | ADAM8/BBC3 | 2 | FALSE | FALSE |
| robust_up | BP | GO:0071276 | cellular response to cadmium ion | 2/1235 | 12/10880 | 0.40257180463854 | 0.999997914989212 | 0.999997914989212 | SUMO1/SOD1 | 2 | FALSE | FALSE |
| robust_up | BP | GO:0071605 | monocyte chemotactic protein-1 production | 2/1235 | 12/10880 | 0.40257180463854 | 0.999997914989212 | 0.999997914989212 | OAS3/OAS1 | 2 | FALSE | FALSE |
| robust_up | BP | GO:0071637 | regulation of monocyte chemotactic protein-1 productio | 2/1235 | 12/10880 | 0.40257180463854 | 0.999997914989212 | 0.999997914989212 | OAS3/OAS1 | 2 | FALSE | FALSE |
| robust_up | BP | GO:0071731 | response to nitric oxide | 2/1235 | 12/10880 | 0.40257180463854 | 0.999997914989212 | 0.999997914989212 | HNRNPD/TRAF2 | 2 | FALSE | FALSE |
| robust_up | BP | GO:0075509 | endocytosis involved in viral entry into host cell | 2/1235 | 12/10880 | 0.40257180463854 | 0.999997914989212 | 0.999997914989212 | KIAA0319L/TPCN1 | 2 | FALSE | FALSE |
| robust_up | BP | GO:0090136 | epithelial cell-cell adhesion | 2/1235 | 12/10880 | 0.40257180463854 | 0.999997914989212 | 0.999997914989212 | PLEKHA7/KIT | 2 | FALSE | FALSE |
| robust_up | BP | GO:0090435 | protein localization to nuclear envelope | 2/1235 | 12/10880 | 0.40257180463854 | 0.999997914989212 | 0.999997914989212 | SUMO1/NUP54 | 2 | FALSE | FALSE |
| robust_up | BP | GO:0098581 | detection of external biotic stimulus | 2/1235 | 12/10880 | 0.40257180463854 | 0.999997914989212 | 0.999997914989212 | HLA-B/NOD1 | 2 | FALSE | FALSE |
| robust_up | BP | GO:0099505 | regulation of presynaptic membrane potential | 2/1235 | 12/10880 | 0.40257180463854 | 0.999997914989212 | 0.999997914989212 | KCNA4/KCNJ3 | 2 | FALSE | FALSE |
| robust_up | BP | GO:1900221 | regulation of amyloid-beta clearance | 2/1235 | 12/10880 | 0.40257180463854 | 0.999997914989212 | 0.999997914989212 | MYOCD/CLU | 2 | FALSE | FALSE |
| robust_up | BP | GO:1900272 | negative regulation of long-term synaptic potentiation | 2/1235 | 12/10880 | 0.40257180463854 | 0.999997914989212 | 0.999997914989212 | C22orf39/PTN | 2 | FALSE | FALSE |
| robust_up | BP | GO:1901525 | negative regulation of mitophagy | 2/1235 | 12/10880 | 0.40257180463854 | 0.999997914989212 | 0.999997914989212 | USP30/RBX1 | 2 | FALSE | FALSE |
| robust_up | BP | GO:1903147 | negative regulation of autophagy of mitochondrion | 2/1235 | 12/10880 | 0.40257180463854 | 0.999997914989212 | 0.999997914989212 | USP30/RBX1 | 2 | FALSE | FALSE |
| robust_up | BP | GO:0042692 | muscle cell differentiation | 39/1235 | 328/10880 | 0.403448536066339 | 0.999997914989212 | 0.999997914989212 | PTGFRN/HDAC9/MYOCD/RGS2/NPPA/FHOD3/MYL2/CXC | 39 | TRUE | FALSE |
| robust_up | BP | GO:0002704 | negative regulation of leukocyte mediated immunity | 6/1235 | 45/10880 | 0.403947240905515 | 0.999997914989212 | 0.999997914989212 | SPN/PARP3/INPP5D/PTPRC/HLA-B/KLRD1 | 6 | FALSE | FALSE |
| robust_up | BP | GO:0007020 | microtubule nucleation | 6/1235 | 45/10880 | 0.403947240905515 | 0.999997914989212 | 0.999997914989212 | MZT1/SLAIN1/PAK1/EML2/CEP192/TUBG2 | 6 | FALSE | FALSE |
| robust_up | BP | GO:0050688 | regulation of defense response to virus | 6/1235 | 45/10880 | 0.403947240905515 | 0.999997914989212 | 0.999997914989212 | PCBP2/SPN/TRIM22/TSPAN32/PARP9/C1QBP | 6 | FALSE | FALSE |
| robust_up | BP | GO:0071897 | DNA biosynthetic process | 16/1235 | 130/10880 | 0.405070563057228 | 0.999997914989212 | 0.999997914989212 | MEAF6/POLI/PARP3/FBXO4/RFC4/RPA1/HMBOX1/SMOC | 16 | FALSE | FALSE |
| robust_up | BP | GO:0010833 | telomere maintenance via telomere lengthening | 8/1235 | 62/10880 | 0.407035642035561 | 0.999997914989212 | 0.999997914989212 | PARP3/FBXO4/RPA1/HMBOX1/HNRNPD/GAR1/SLX4/DC | 8 | FALSE | FALSE |
| robust_up | BP | GO:0097194 | execution phase of apoptosis | 8/1235 | 62/10880 | 0.407035642035561 | 0.999997914989212 | 0.999997914989212 | BAX/NMNAT1/BLCAP/BNIP1/CDK5RAP3/CASP8/BBC3/C | 8 | FALSE | FALSE |
| robust_up | BP | GO:0006959 | humoral immune response | 12/1235 | 96/10880 | 0.407415329757091 | 0.999997914989212 | 0.999997914989212 | CXCL9/HMGN2/PTPRC/GAPDH/C1QBP/PSMB10/B2M/CL | 12 | FALSE | FALSE |
| robust_up | BP | GO:0008608 | attachment of spindle microtubules to kinetochore | 5/1235 | 37/10880 | 0.412373641701886 | 0.999997914989212 | 0.999997914989212 | SKA2/EML4/RAB24/BOD1/CCNB1 | 5 | FALSE | FALSE |
| robust_up | BP | GO:0032964 | collagen biosynthetic process | 5/1235 | 37/10880 | 0.412373641701886 | 0.999997914989212 | 0.999997914989212 | CBX8/P3H3/INHBA/ITGA2/PCOLCE | 5 | FALSE | FALSE |
| robust_up | BP | GO:0035794 | positive regulation of mitochondrial membrane permeab | 5/1235 | 37/10880 | 0.412373641701886 | 0.999997914989212 | 0.999997914989212 | BAX/IER3/ZNF205/MPV17L/BAK1 | 5 | FALSE | FALSE |
| robust_up | BP | GO:0070169 | positive regulation of biomineral tissue development | 5/1235 | 37/10880 | 0.412373641701886 | 0.999997914989212 | 0.999997914989212 | ISG15/ATRAID/ACVR2A/PTN/MEF2C | 5 | FALSE | FALSE |
| robust_up | BP | GO:1902991 | regulation of amyloid precursor protein catabolic proces | 5/1235 | 37/10880 | 0.412373641701886 | 0.999997914989212 | 0.999997914989212 | SORL1/CLU/GGA3/PIN1/BIN1 | 5 | FALSE | FALSE |
| robust_up | BP | GO:0072521 | purine-containing compound metabolic process | 52/1235 | 442/10880 | 0.41268827768582 | 0.999997914989212 | 0.999997914989212 | HSD17B12/NPPA/SLC16A9/HPRT1/BPNT1/NDUFB8/PPC | 52 | TRUE | FALSE |
| robust_up | BP | GO:0008016 | regulation of heart contraction | 20/1235 | 165/10880 | 0.41281722113104 | 0.999997914989212 | 0.999997914989212 | SCN2B/RGS2/NPPA/IRX5/MYL2/TNNI3/SUMO1/NOS1/A | 20 | TRUE | FALSE |

| set | ONTOLOGY | ID | Description | GeneRatio | BgRatio | pvalue | p.adjust | qvalue | geneID | Count | contains_NPPA | contains_NPPB |
|---|---|---|---|---|---|---|---|---|---|---|---|---|
| robust_up | BP | GO:0050767 | regulation of neurogenesis | 31/1235 | 260/10880 | 0.41347212666091 | 0.999997914989212 | 0.999997914989212 | SEMA5A/SORL1/CAMK2B/THY1/IL34/MAP6/GFAP/MME | 31 | FALSE | FALSE |
| robust_up | BP | GO:0031401 | positive regulation of protein modification process | 34/1235 | 286/10880 | 0.413796544910659 | 0.999997914989212 | 0.999997914989212 | UNC119/ZNF268/IL34/ARRDC3/CTF1/FBXO4/PARP14/PT | 34 | FALSE | FALSE |
| robust_up | BP | GO:0002687 | positive regulation of leukocyte migration | 13/1235 | 105/10880 | 0.413900126327235 | 0.999997914989212 | 0.999997914989212 | JAM3/THY1/IL34/SPN/ADAM8/ITGA4/C1QBP/MDK/VEG | 13 | FALSE | FALSE |
| robust_up | BP | GO:0003231 | cardiac ventricle development | 13/1235 | 105/10880 | 0.413900126327235 | 0.999997914989212 | 0.999997914989212 | MYOCD/MYL2/TNNI3/TNNI1/PRDM1/FZD1/FZD2/DAND | 13 | FALSE | FALSE |
| robust_up | BP | GO:0007224 | smoothened signaling pathway | 13/1235 | 105/10880 | 0.413900126327235 | 0.999997914989212 | 0.999997914989212 | PRKACB/EXT1/TTC23/HERC4/TMEM231/KCTD6/MKS1/G | 13 | FALSE | FALSE |
| robust_up | BP | GO:0046661 | male sex differentiation | 13/1235 | 105/10880 | 0.413900126327235 | 0.999997914989212 | 0.999997914989212 | BAX/CCND1/AGO4/WDR48/ESR1/ACVR2A/MSH2/INHBA | 13 | FALSE | FALSE |
| robust_up | BP | GO:0048863 | stem cell differentiation | 23/1235 | 191/10880 | 0.414455059656242 | 0.999997914989212 | 0.999997914989212 | SEMA5A/MYOCD/EXT1/KLHL12/OCIAD1/SEMA5B/PTPRC | 23 | FALSE | FALSE |
| robust_up | BP | GO:0007004 | telomere maintenance via telomerase | 7/1235 | 54/10880 | 0.415610896684638 | 0.999997914989212 | 0.999997914989212 | PARP3/FBXO4/RPA1/HMBOX1/HNRNPD/GAR1/DCP2 | 7 | FALSE | FALSE |
| robust_up | BP | GO:0035249 | synaptic transmission, glutamatergic | 7/1235 | 54/10880 | 0.415610896684638 | 0.999997914989212 | 0.999997914989212 | FRRS1L/EXT1/GRM1/HOMER2/NR3C1/MEF2C/NAPB | 7 | FALSE | FALSE |
| robust_up | BP | GO:0008088 | axo-dendritic transport | 9/1235 | 71/10880 | 0.41604653610877 | 0.999997914989212 | 0.999997914989212 | HSPB1/AP3M2/BLOC1S5/DLG2/UCHL1/KIF1A/SOD1/BLC | 9 | FALSE | FALSE |
| robust_up | BP | GO:0051262 | protein tetramerization | 9/1235 | 71/10880 | 0.41604653610877 | 0.999997914989212 | 0.999997914989212 | HPRT1/SNUPN/EVL/B2M/CBY1/HSD17B8/CRYZ/CBR4/S | 9 | FALSE | FALSE |
| robust_up | BP | GO:0060419 | heart growth | 9/1235 | 71/10880 | 0.41604653610877 | 0.999997914989212 | 0.999997914989212 | RGS2/NPPA/TENM4/RGS4/PAK1/MEF2C/TBX5/CCNB1/C | 9 | TRUE | FALSE |
| robust_up | BP | GO:0019220 | regulation of phosphate metabolic process | 51/1235 | 434/10880 | 0.417418213461384 | 0.999997914989212 | 0.999997914989212 | HSPB1/UNC119/NPPA/ZNF268/THY1/IL34/CTF1/DYNLL | 51 | TRUE | FALSE |
| robust_up | BP | GO:0006260 | DNA replication | 27/1235 | 226/10880 | 0.418920817031133 | 0.999997914989212 | 0.999997914989212 | ORC2/ORC6/HELB/MEAF6/RECQL/DYNLL1/POLI/RFC4/ | 27 | FALSE | FALSE |
| robust_up | BP | GO:0071706 | tumor necrosis factor superfamily cytokine production | 14/1235 | 114/10880 | 0.419738563502884 | 0.999997914989212 | 0.999997914989212 | HSPB1/SPN/ADAM8/OAS3/PTPRC/OAS1/OAS2/CLU/HDA | 14 | FALSE | FALSE |
| robust_up | BP | GO:1903555 | regulation of tumor necrosis factor superfamily cytokine | 14/1235 | 114/10880 | 0.419738563502884 | 0.999997914989212 | 0.999997914989212 | HSPB1/SPN/ADAM8/OAS3/PTPRC/OAS1/OAS2/CLU/HDA | 14 | FALSE | FALSE |
| robust_up | BP | GO:0099537 | trans-synaptic signaling | 53/1235 | 452/10880 | 0.421541006085002 | 0.999997914989212 | 0.999997914989212 | SCN2B/NCDN/CADPS/FRRS1L/UNC119/EXT1/CAMK2B/G | 53 | FALSE | FALSE |
| robust_up | BP | GO:0003230 | cardiac atrium development | 4/1235 | 29/10880 | 0.421666858119704 | 0.999997914989212 | 0.999997914989212 | DAND5/MDM4/TBX5/NPHP3 | 4 | FALSE | FALSE |
| robust_up | BP | GO:0010614 | negative regulation of cardiac muscle hypertrophy | 4/1235 | 29/10880 | 0.421666858119704 | 0.999997914989212 | 0.999997914989212 | RGS2/APLN/RGS4/PAK1 | 4 | FALSE | FALSE |
| robust_up | BP | GO:0010934 | macrophage cytokine production | 4/1235 | 29/10880 | 0.421666858119704 | 0.999997914989212 | 0.999997914989212 | NLRX1/CUEDC2/NOD1/CD74 | 4 | FALSE | FALSE |
| robust_up | BP | GO:0010935 | regulation of macrophage cytokine production | 4/1235 | 29/10880 | 0.421666858119704 | 0.999997914989212 | 0.999997914989212 | NLRX1/CUEDC2/NOD1/CD74 | 4 | FALSE | FALSE |
| robust_up | BP | GO:0019082 | viral protein processing | 4/1235 | 29/10880 | 0.421666858119704 | 0.999997914989212 | 0.999997914989212 | SPCS1/PARP9/PRMT1/PARP10 | 4 | FALSE | FALSE |
| robust_up | BP | GO:0045823 | positive regulation of heart contraction | 4/1235 | 29/10880 | 0.421666858119704 | 0.999997914989212 | 0.999997914989212 | RGS2/NPPA/APLN/RGS4 | 4 | TRUE | FALSE |
| robust_up | BP | GO:0046686 | response to cadmium ion | 4/1235 | 29/10880 | 0.421666858119704 | 0.999997914989212 | 0.999997914989212 | SUMO1/SLC30A1/SOD1/KIT | 4 | FALSE | FALSE |
| robust_up | BP | GO:0048199 | vesicle targeting, to, from or within Golgi | 4/1235 | 29/10880 | 0.421666858119704 | 0.999997914989212 | 0.999997914989212 | TRAPPC2/KLHL12/PDCD6/CEP19 | 4 | FALSE | FALSE |
| robust_up | BP | GO:0051642 | centrosome localization | 4/1235 | 29/10880 | 0.421666858119704 | 0.999997914989212 | 0.999997914989212 | CCDC141/MAD2L1/SPOUT1/IFT20 | 4 | FALSE | FALSE |
| robust_up | BP | GO:0061842 | microtubule organizing center localization | 4/1235 | 29/10880 | 0.421666858119704 | 0.999997914989212 | 0.999997914989212 | CCDC141/MAD2L1/SPOUT1/IFT20 | 4 | FALSE | FALSE |
| robust_up | BP | GO:0070192 | chromosome organization involved in meiotic cell cycle | 4/1235 | 29/10880 | 0.421666858119704 | 0.999997914989212 | 0.999997914989212 | AGO4/SIRT7/MAEL/MCMDC2 | 4 | FALSE | FALSE |
| robust_up | BP | GO:0090278 | negative regulation of peptide hormone secretion | 4/1235 | 29/10880 | 0.421666858119704 | 0.999997914989212 | 0.999997914989212 | VSNL1/PFKL/SIRT4/PSMD9 | 4 | FALSE | FALSE |
| robust_up | BP | GO:0097345 | mitochondrial outer membrane permeabilization | 4/1235 | 29/10880 | 0.421666858119704 | 0.999997914989212 | 0.999997914989212 | IER3/ZNF205/MPV17L/BAK1 | 4 | FALSE | FALSE |
| robust_up | BP | GO:1903524 | positive regulation of blood circulation | 4/1235 | 29/10880 | 0.421666858119704 | 0.999997914989212 | 0.999997914989212 | RGS2/NPPA/APLN/RGS4 | 4 | TRUE | FALSE |
| robust_up | BP | GO:0007229 | integrin-mediated signaling pathway | 12/1235 | 97/10880 | 0.421869857729072 | 0.999997914989212 | 0.999997914989212 | APOA1/THY1/COL16A1/ISG15/ITGA4/FYB1/TSPAN32/ITG | 12 | FALSE | FALSE |
| robust_up | BP | GO:0034341 | response to type II interferon | 12/1235 | 97/10880 | 0.421869857729072 | 0.999997914989212 | 0.999997914989212 | GBP1/ZNF697/NLRC5/PARP14/GAPDH/PARP9/CAMK2A/ | 12 | FALSE | FALSE |
| robust_up | BP | GO:0051174 | regulation of phosphorus metabolic process | 51/1235 | 435/10880 | 0.424307882765942 | 0.999997914989212 | 0.999997914989212 | HSPB1/UNC119/NPPA/ZNF268/THY1/IL34/CTF1/DYNLL | 51 | TRUE | FALSE |
| robust_up | BP | GO:0090407 | organophosphate biosynthetic process | 58/1235 | 496/10880 | 0.424628334589591 | 0.999997914989212 | 0.999997914989212 | HSD17B12/APOA1/NPPA/DPM1/HPRT1/BPNT1/NDUFB8 | 58 | TRUE | FALSE |
| robust_up | BP | GO:0007565 | female pregnancy | 15/1235 | 123/10880 | 0.425042687294106 | 0.999997914989212 | 0.999997914989212 | RGS2/NPPA/COL16A1/PRDM1/IL11RA/ESR1/C1QBP/SO | 15 | TRUE | FALSE |
| robust_up | BP | GO:0002183 | cytoplasmic translational initiation | 6/1235 | 46/10880 | 0.425085364817065 | 0.999997914989212 | 0.999997914989212 | IMPACT/FBXO4/EIF2D/DENR/EIF4A2/MCTS1 | 6 | FALSE | FALSE |
| robust_up | BP | GO:0060998 | regulation of dendritic spine development | 6/1235 | 46/10880 | 0.425085364817065 | 0.999997914989212 | 0.999997914989212 | CAMK2B/MAPRE3/SLC30A1/KIF1A/MEF2C/CPEB3 | 6 | FALSE | FALSE |
| robust_up | BP | GO:0070231 | T cell apoptotic process | 6/1235 | 46/10880 | 0.425085364817065 | 0.999997914989212 | 0.999997914989212 | BAX/ADAM8/BAK1/BBC3/GPAM/LMBR1L | 6 | FALSE | FALSE |
| robust_up | BP | GO:1903146 | regulation of autophagy of mitochondrion | 6/1235 | 46/10880 | 0.425085364817065 | 0.999997914989212 | 0.999997914989212 | USP30/CAMKK2/RBX1/OMA1/TOMM7/PARL | 6 | FALSE | FALSE |
| robust_up | BP | GO:0006091 | generation of precursor metabolites and energy | 46/1235 | 392/10880 | 0.427947991007939 | 0.999997914989212 | 0.999997914989212 | TYRP1/COX7A2L/NDUFB8/FECH/NDUFV3/PPP1R3C/ACA | 46 | FALSE | FALSE |
| robust_up | BP | GO:0007292 | female gamete generation | 11/1235 | 89/10880 | 0.430418834815525 | 0.999997914989212 | 0.999997914989212 | SKA2/GAS2/PAQR7/MDK/RAB24/SHB/PTN/INHBA/MCM | 11 | FALSE | FALSE |
| robust_up | BP | GO:0060972 | left/right pattern formation | 11/1235 | 89/10880 | 0.430418834815525 | 0.999997914989212 | 0.999997914989212 | DPCD/DYNC2LI1/CCDC40/MKS1/ACVR2A/RTTN/DAND5/ | 11 | FALSE | FALSE |
| robust_up | BP | GO:0002710 | negative regulation of T cell mediated immunity | 3/1235 | 21/10880 | 0.432064958487233 | 0.999997914989212 | 0.999997914989212 | SPN/PTPRC/KLRD1 | 3 | FALSE | FALSE |
| robust_up | BP | GO:0002862 | negative regulation of inflammatory response to antigen | 3/1235 | 21/10880 | 0.432064958487233 | 0.999997914989212 | 0.999997914989212 | SPN/PSMB4/PLK2 | 3 | FALSE | FALSE |
| robust_up | BP | GO:0006304 | DNA modification | 3/1235 | 21/10880 | 0.432064958487233 | 0.999997914989212 | 0.999997914989212 | UNG/PARP3/MUTYH | 3 | FALSE | FALSE |
| robust_up | BP | GO:0010460 | positive regulation of heart rate | 3/1235 | 21/10880 | 0.432064958487233 | 0.999997914989212 | 0.999997914989212 | NPPA/APLN/RGS4 | 3 | TRUE | FALSE |
| robust_up | BP | GO:0015813 | L-glutamate transmembrane transport | 3/1235 | 21/10880 | 0.432064958487233 | 0.999997914989212 | 0.999997914989212 | GRM1/TTYH2/SLC38A6 | 3 | FALSE | FALSE |
| robust_up | BP | GO:0034508 | centromere complex assembly | 3/1235 | 21/10880 | 0.432064958487233 | 0.999997914989212 | 0.999997914989212 | POGZ/MIS18A/CENPP | 3 | FALSE | FALSE |
| robust_up | BP | GO:0036344 | platelet morphogenesis | 3/1235 | 21/10880 | 0.432064958487233 | 0.999997914989212 | 0.999997914989212 | CIB1/MEF2C/CASP9 | 3 | FALSE | FALSE |
| robust_up | BP | GO:0045577 | regulation of B cell differentiation | 3/1235 | 21/10880 | 0.432064958487233 | 0.999997914989212 | 0.999997914989212 | HMGB3/INPP5D/INHBA | 3 | FALSE | FALSE |
| robust_up | BP | GO:0046037 | GMP metabolic process | 3/1235 | 21/10880 | 0.432064958487233 | 0.999997914989212 | 0.999997914989212 | HPRT1/DLG2/GUK1 | 3 | FALSE | FALSE |
| robust_up | BP | GO:0046457 | prostanoid biosynthetic process | 3/1235 | 21/10880 | 0.432064958487233 | 0.999997914989212 | 0.999997914989212 | PTGDS/CTHRC1/CD74 | 3 | FALSE | FALSE |
| robust_up | BP | GO:0046949 | fatty-acyl-CoA biosynthetic process | 3/1235 | 21/10880 | 0.432064958487233 | 0.999997914989212 | 0.999997914989212 | HSD17B12/ACSL6/CBR4 | 3 | FALSE | FALSE |
| robust_up | BP | GO:0051497 | negative regulation of stress fiber assembly | 3/1235 | 21/10880 | 0.432064958487233 | 0.999997914989212 | 0.999997914989212 | STMN1/PHLDB2/CGNL1 | 3 | FALSE | FALSE |
| robust_up | BP | GO:0060351 | cartilage development involved in endochondral bone | 3/1235 | 21/10880 | 0.432064958487233 | 0.999997914989212 | 0.999997914989212 | EXT1/IFT80/COL27A1 | 3 | FALSE | FALSE |
| robust_up | BP | GO:0071786 | endoplasmic reticulum tubular network organization | 3/1235 | 21/10880 | 0.432064958487233 | 0.999997914989212 | 0.999997914989212 | TMEM170A/REEP4/REEP1 | 3 | FALSE | FALSE |
| robust_up | BP | GO:0099174 | regulation of presynapse organization | 3/1235 | 21/10880 | 0.432064958487233 | 0.999997914989212 | 0.999997914989212 | IL1RAP/FZD1/SNCA | 3 | FALSE | FALSE |
| robust_up | BP | GO:1900745 | positive regulation of p38MAPK cascade | 3/1235 | 21/10880 | 0.432064958487233 | 0.999997914989212 | 0.999997914989212 | GADD45A/PRMT1/HAND2 | 3 | FALSE | FALSE |
| robust_up | BP | GO:1902018 | negative regulation of cilium assembly | 3/1235 | 21/10880 | 0.432064958487233 | 0.999997914989212 | 0.999997914989212 | LIMK2/KIF24/ODF2L | 3 | FALSE | FALSE |
| robust_up | BP | GO:0001906 | cell killing | 14/1235 | 115/10880 | 0.433063057300735 | 0.999997914989212 | 0.999997914989212 | HPRT1/GSDMB/CXCL9/GBP1/HMGN2/INPP5D/PTPRC/G | 14 | FALSE | FALSE |
| robust_up | BP | GO:0003208 | cardiac ventricle morphogenesis | 7/1235 | 55/10880 | 0.43496469027726 | 0.999997914989212 | 0.999997914989212 | MYL2/TNNI3/TNNI1/HAND2/PTCD2/MEF2C/TBX5 | 7 | FALSE | FALSE |

| set | ONTOLOGY | ID | Description | GeneRatio | BgRatio | pvalue | p.adjust | qvalue | geneID | Count | contains_NPPA | contains_NPPB |
|---|---|---|---|---|---|---|---|---|---|---|---|---|
| robust_up | BP | GO:0006278 | RNA-templated DNA biosynthetic process | 7/1235 | 55/10880 | 0.43496469027726 | 0.999997914989212 | 0.999997914989212 | PARP3/FBXO4/RPA1/HMBOX1/HNRNPD/GAR1/DCP2 | 7 | FALSE | FALSE |
| robust_up | BP | GO:0043113 | receptor clustering | 7/1235 | 55/10880 | 0.43496469027726 | 0.999997914989212 | 0.999997914989212 | FRRS1L/COLQ/THY1/ITGA4/DLG2/PTN/AGRN | 7 | FALSE | FALSE |
| robust_up | BP | GO:0051148 | negative regulation of muscle cell differentiation | 7/1235 | 55/10880 | 0.43496469027726 | 0.999997914989212 | 0.999997914989212 | MYOCD/RGS2/RGS4/PAK1/HDAC3/FZD7/BHLHE41 | 7 | FALSE | FALSE |
| robust_up | BP | GO:0060415 | muscle tissue morphogenesis | 7/1235 | 55/10880 | 0.43496469027726 | 0.999997914989212 | 0.999997914989212 | MYL2/TNNI3/TNNI1/FZD1/EFEMP2/FZD2/PTCD2 | 7 | FALSE | FALSE |
| robust_up | BP | GO:1904892 | regulation of receptor signaling pathway via STAT | 7/1235 | 55/10880 | 0.43496469027726 | 0.999997914989212 | 0.999997914989212 | OCIAD1/PARP14/PTPRC/WDR48/GADD45A/CAMK2A/KIT | 7 | FALSE | FALSE |
| robust_up | BP | GO:0050919 | negative chemotaxis | 5/1235 | 38/10880 | 0.435763188971898 | 0.999997914989212 | 0.999997914989212 | SEMA5A/APOA1/SEMA5B/EPHA7/SEMA6C | 5 | FALSE | FALSE |
| robust_up | BP | GO:0071622 | regulation of granulocyte chemotaxis | 5/1235 | 38/10880 | 0.435763188971898 | 0.999997914989212 | 0.999997914989212 | JAM3/IL34/C1QBP/MDK/CD74 | 5 | FALSE | FALSE |
| robust_up | BP | GO:0071711 | basement membrane organization | 5/1235 | 38/10880 | 0.435763188971898 | 0.999997914989212 | 0.999997914989212 | EXT1/HPN/GAS2/PXDNL/PHLDB2 | 5 | FALSE | FALSE |
| robust_up | BP | GO:0090102 | cochlea development | 5/1235 | 38/10880 | 0.435763188971898 | 0.999997914989212 | 0.999997914989212 | HPN/FZD2/SLITRK6/IFT20/CTHRC1 | 5 | FALSE | FALSE |
| robust_up | BP | GO:2000243 | positive regulation of reproductive process | 5/1235 | 38/10880 | 0.435763188971898 | 0.999997914989212 | 0.999997914989212 | BAX/CDC25A/C1QBP/INHBA/CIB1 | 5 | FALSE | FALSE |
| robust_up | BP | GO:1902850 | microtubule cytoskeleton organization involved in mitos | 15/1235 | 124/10880 | 0.437893661482882 | 0.999997914989212 | 0.999997914989212 | MZT1/PARP3/DCTN6/PTPA/MAD2L1/STMN1/HDAC3/W[illegible] | 15 | FALSE | FALSE |
| robust_up | BP | GO:0051338 | regulation of transferase activity | 27/1235 | 228/10880 | 0.437897439456147 | 0.999997914989212 | 0.999997914989212 | UNC119/NPPA/THY1/ARRDC3/PABPN1/RFC4/PKIA/NLRC | 27 | TRUE | FALSE |
| robust_up | BP | GO:0045637 | regulation of myeloid cell differentiation | 18/1235 | 150/10880 | 0.438523380954136 | 0.999997914989212 | 0.999997914989212 | MTURN/IL34/HMGB3/ISG15/INPP5D/ANKRD54/LRRC17 | 18 | FALSE | FALSE |
| robust_up | BP | GO:0007268 | chemical synaptic transmission | 52/1235 | 446/10880 | 0.440019575118488 | 0.999997914989212 | 0.999997914989212 | SCN2B/NCDN/CADPS/FRRS1L/UNC119/EXT1/CAMK2B/G | 52 | FALSE | FALSE |
| robust_up | BP | GO:0098916 | anterograde trans-synaptic signaling | 52/1235 | 446/10880 | 0.440019575118488 | 0.999997914989212 | 0.999997914989212 | SCN2B/NCDN/CADPS/FRRS1L/UNC119/EXT1/CAMK2B/G | 52 | FALSE | FALSE |
| robust_up | BP | GO:0001676 | long-chain fatty acid metabolic process | 8/1235 | 64/10880 | 0.44299680088149 | 0.999997914989212 | 0.999997914989212 | EHHADH/ACOT1/ACSL6/AIG1/ACAA1/MGST3/SCP2/CTH | 8 | FALSE | FALSE |
| robust_up | BP | GO:0071260 | cellular response to mechanical stimulus | 8/1235 | 64/10880 | 0.44299680088149 | 0.999997914989212 | 0.999997914989212 | NPPA/CRADD/HDAC3/GADD45A/CASP1/CASP8/BAK1/IT | 8 | TRUE | FALSE |
| robust_up | BP | GO:0002438 | acute inflammatory response to antigenic stimulus | 2/1235 | 13/10880 | 0.443682000018885 | 0.999997914989212 | 0.999997914989212 | EXT1/SPN | 2 | FALSE | FALSE |
| robust_up | BP | GO:0006465 | signal peptide processing | 2/1235 | 13/10880 | 0.443682000018885 | 0.999997914989212 | 0.999997914989212 | SPCS1/PARL | 2 | FALSE | FALSE |
| robust_up | BP | GO:0008356 | asymmetric cell division | 2/1235 | 13/10880 | 0.443682000018885 | 0.999997914989212 | 0.999997914989212 | ARHGEF2/DOCK7 | 2 | FALSE | FALSE |
| robust_up | BP | GO:0009190 | cyclic nucleotide biosynthetic process | 2/1235 | 13/10880 | 0.443682000018885 | 0.999997914989212 | 0.999997914989212 | NPPA/ADCY7 | 2 | TRUE | FALSE |
| robust_up | BP | GO:0009263 | deoxyribonucleotide biosynthetic process | 2/1235 | 13/10880 | 0.443682000018885 | 0.999997914989212 | 0.999997914989212 | CMPK2/GUK1 | 2 | FALSE | FALSE |
| robust_up | BP | GO:0009265 | 2'-deoxyribonucleotide biosynthetic process | 2/1235 | 13/10880 | 0.443682000018885 | 0.999997914989212 | 0.999997914989212 | CMPK2/GUK1 | 2 | FALSE | FALSE |
| robust_up | BP | GO:0010457 | centriole-centriole cohesion | 2/1235 | 13/10880 | 0.443682000018885 | 0.999997914989212 | 0.999997914989212 | RTTN/CCDC102B | 2 | FALSE | FALSE |
| robust_up | BP | GO:0014004 | microglia differentiation | 2/1235 | 13/10880 | 0.443682000018885 | 0.999997914989212 | 0.999997914989212 | MFSD8/NR3C1 | 2 | FALSE | FALSE |
| robust_up | BP | GO:0014029 | neural crest formation | 2/1235 | 13/10880 | 0.443682000018885 | 0.999997914989212 | 0.999997914989212 | KLHL12/PDCD6 | 2 | FALSE | FALSE |
| robust_up | BP | GO:0014745 | negative regulation of muscle adaptation | 2/1235 | 13/10880 | 0.443682000018885 | 0.999997914989212 | 0.999997914989212 | APLN/NOL3 | 2 | FALSE | FALSE |
| robust_up | BP | GO:0019896 | axonal transport of mitochondrion | 2/1235 | 13/10880 | 0.443682000018885 | 0.999997914989212 | 0.999997914989212 | UCHL1/TRAK1 | 2 | FALSE | FALSE |
| robust_up | BP | GO:0030202 | heparin proteoglycan metabolic process | 2/1235 | 13/10880 | 0.443682000018885 | 0.999997914989212 | 0.999997914989212 | EXT1/XYLT2 | 2 | FALSE | FALSE |
| robust_up | BP | GO:0030575 | nuclear body organization | 2/1235 | 13/10880 | 0.443682000018885 | 0.999997914989212 | 0.999997914989212 | VRK1/SUMO1 | 2 | FALSE | FALSE |
| robust_up | BP | GO:0030808 | regulation of nucleotide biosynthetic process | 2/1235 | 13/10880 | 0.443682000018885 | 0.999997914989212 | 0.999997914989212 | DNAJC30/NDUFC2 | 2 | FALSE | FALSE |
| robust_up | BP | GO:0033145 | positive regulation of intracellular steroid hormone rec | 2/1235 | 13/10880 | 0.443682000018885 | 0.999997914989212 | 0.999997914989212 | PAK1/SKP2 | 2 | FALSE | FALSE |
| robust_up | BP | GO:0034982 | mitochondrial protein processing | 2/1235 | 13/10880 | 0.443682000018885 | 0.999997914989212 | 0.999997914989212 | SIRT4/OMA1 | 2 | FALSE | FALSE |
| robust_up | BP | GO:0042069 | regulation of catecholamine metabolic process | 2/1235 | 13/10880 | 0.443682000018885 | 0.999997914989212 | 0.999997914989212 | HPRT1/SNCA | 2 | FALSE | FALSE |
| robust_up | BP | GO:0042559 | pteridine-containing compound biosynthetic process | 2/1235 | 13/10880 | 0.443682000018885 | 0.999997914989212 | 0.999997914989212 | PCBD2/QDPR | 2 | FALSE | FALSE |
| robust_up | BP | GO:0046385 | deoxyribose phosphate biosynthetic process | 2/1235 | 13/10880 | 0.443682000018885 | 0.999997914989212 | 0.999997914989212 | CMPK2/GUK1 | 2 | FALSE | FALSE |
| robust_up | BP | GO:0046598 | positive regulation of viral entry into host cell | 2/1235 | 13/10880 | 0.443682000018885 | 0.999997914989212 | 0.999997914989212 | CD74/LGALS1 | 2 | FALSE | FALSE |
| robust_up | BP | GO:0050687 | negative regulation of defense response to virus | 2/1235 | 13/10880 | 0.443682000018885 | 0.999997914989212 | 0.999997914989212 | PCBP2/C1QBP | 2 | FALSE | FALSE |
| robust_up | BP | GO:0060211 | regulation of nuclear-transcribed mRNA poly(A) tail shor | 2/1235 | 13/10880 | 0.443682000018885 | 0.999997914989212 | 0.999997914989212 | POLR2G/CPEB3 | 2 | FALSE | FALSE |
| robust_up | BP | GO:0060213 | positive regulation of nuclear-transcribed mRNA poly(A) | 2/1235 | 13/10880 | 0.443682000018885 | 0.999997914989212 | 0.999997914989212 | POLR2G/CPEB3 | 2 | FALSE | FALSE |
| robust_up | BP | GO:0060340 | positive regulation of type I interferon-mediated signal | 2/1235 | 13/10880 | 0.443682000018885 | 0.999997914989212 | 0.999997914989212 | NLRC5/IRF7 | 2 | FALSE | FALSE |
| robust_up | BP | GO:0060602 | branch elongation of an epithelium | 2/1235 | 13/10880 | 0.443682000018885 | 0.999997914989212 | 0.999997914989212 | ESR1/FGF1 | 2 | FALSE | FALSE |
| robust_up | BP | GO:0060706 | cell differentiation involved in embryonic placenta dev | 2/1235 | 13/10880 | 0.443682000018885 | 0.999997914989212 | 0.999997914989212 | PRDM1/CASP8 | 2 | FALSE | FALSE |
| robust_up | BP | GO:0075294 | positive regulation by symbiont of entry into host | 2/1235 | 13/10880 | 0.443682000018885 | 0.999997914989212 | 0.999997914989212 | CD74/LGALS1 | 2 | FALSE | FALSE |
| robust_up | BP | GO:0090030 | regulation of steroid hormone biosynthetic process | 2/1235 | 13/10880 | 0.443682000018885 | 0.999997914989212 | 0.999997914989212 | CLCN2/NR3C1 | 2 | FALSE | FALSE |
| robust_up | BP | GO:0090266 | regulation of mitotic cell cycle spindle assembly checkpo | 2/1235 | 13/10880 | 0.443682000018885 | 0.999997914989212 | 0.999997914989212 | MAD2L1/CCNB1 | 2 | FALSE | FALSE |
| robust_up | BP | GO:0098734 | macromolecule depalmitoylation | 2/1235 | 13/10880 | 0.443682000018885 | 0.999997914989212 | 0.999997914989212 | LYPLAL1/ABHD10 | 2 | FALSE | FALSE |
| robust_up | BP | GO:0160049 | negative regulation of cGAS/STING signaling pathway | 2/1235 | 13/10880 | 0.443682000018885 | 0.999997914989212 | 0.999997914989212 | PCBP2/LYPLAL1 | 2 | FALSE | FALSE |
| robust_up | BP | GO:1900371 | regulation of purine nucleotide biosynthetic process | 2/1235 | 13/10880 | 0.443682000018885 | 0.999997914989212 | 0.999997914989212 | DNAJC30/NDUFC2 | 2 | FALSE | FALSE |
| robust_up | BP | GO:1901739 | regulation of myoblast fusion | 2/1235 | 13/10880 | 0.443682000018885 | 0.999997914989212 | 0.999997914989212 | CXCL9/TMEM182 | 2 | FALSE | FALSE |
| robust_up | BP | GO:1903504 | regulation of mitotic spindle checkpoint | 2/1235 | 13/10880 | 0.443682000018885 | 0.999997914989212 | 0.999997914989212 | MAD2L1/CCNB1 | 2 | FALSE | FALSE |
| robust_up | BP | GO:1904177 | regulation of adipose tissue development | 2/1235 | 13/10880 | 0.443682000018885 | 0.999997914989212 | 0.999997914989212 | SORL1/NMNAT1 | 2 | FALSE | FALSE |
| robust_up | BP | GO:2000831 | regulation of steroid hormone secretion | 2/1235 | 13/10880 | 0.443682000018885 | 0.999997914989212 | 0.999997914989212 | POMC/CRY2 | 2 | FALSE | FALSE |
| robust_up | BP | GO:2001169 | regulation of ATP biosynthetic process | 2/1235 | 13/10880 | 0.443682000018885 | 0.999997914989212 | 0.999997914989212 | DNAJC30/NDUFC2 | 2 | FALSE | FALSE |
| robust_up | BP | GO:0009799 | specification of symmetry | 11/1235 | 90/10880 | 0.445544223413452 | 0.999997914989212 | 0.999997914989212 | DPCD/DYNC2LI1/CCDC40/MKS1/ACVR2A/RTTN/DAND5/ | 11 | FALSE | FALSE |
| robust_up | BP | GO:0009855 | determination of bilateral symmetry | 11/1235 | 90/10880 | 0.445544223413452 | 0.999997914989212 | 0.999997914989212 | DPCD/DYNC2LI1/CCDC40/MKS1/ACVR2A/RTTN/DAND5/ | 11 | FALSE | FALSE |
| robust_up | BP | GO:0030705 | cytoskeleton-dependent intracellular transport | 20/1235 | 168/10880 | 0.446008402428113 | 0.999997914989212 | 0.999997914989212 | KIF13A/HSPB1/MAP6/BICD1/DYNLL1/AP3M2/BLOC1S5/ | 20 | FALSE | FALSE |
| robust_up | BP | GO:0006284 | base-excision repair | 6/1235 | 47/10880 | 0.44611099165543 | 0.999997914989212 | 0.999997914989212 | UNG/PNKP/RPA1/RBX1/RPA3/MUTYH | 6 | FALSE | FALSE |
| robust_up | BP | GO:0051289 | protein homotetramerization | 6/1235 | 47/10880 | 0.44611099165543 | 0.999997914989212 | 0.999997914989212 | HPRT1/EVL/B2M/CBY1/CRYZ/CBR4 | 6 | FALSE | FALSE |
| robust_up | BP | GO:0002285 | lymphocyte activation involved in immune response | 17/1235 | 142/10880 | 0.446413060351056 | 0.999997914989212 | 0.999997914989212 | UNG/SPN/STAT4/PARP3/PTPRC/MDK/KMT5C/SHB/MSH | 17 | FALSE | FALSE |
| robust_up | BP | GO:0065004 | protein-DNA complex assembly | 17/1235 | 142/10880 | 0.446413060351056 | 0.999997914989212 | 0.999997914989212 | MED11/RAD52/HMBOX1/NAP1L3/ESR1/POGZ/BRF2/M | 17 | FALSE | FALSE |
| robust_up | BP | GO:0009117 | nucleotide metabolic process | 45/1235 | 386/10880 | 0.447819523096886 | 0.999997914989212 | 0.999997914989212 | NPPA/UNG/HPRT1/BPNT1/NDUFB8/DNPH1/CMPK2/ND[illegible] | 45 | TRUE | FALSE |

| set | ONTOLOGY | ID | Description | GeneRatio | BgRatio | pvalue | p.adjust | qvalue | geneID | Count | contains_NPPA | contains_NPPB |
|---|---|---|---|---|---|---|---|---|---|---|---|---|
| robust_up | BP | GO:0001774 | microglial cell activation | 4/1235 | 30/10880 | 0.448154794921959 | 0.999997914989212 | 0.999997914989212 | PTPRC/CLU/IFNGR2/SNCA | 4 | FALSE | FALSE |
| robust_up | BP | GO:0014741 | negative regulation of muscle hypertrophy | 4/1235 | 30/10880 | 0.448154794921959 | 0.999997914989212 | 0.999997914989212 | RGS2/APLN/RGS4/PAK1 | 4 | FALSE | FALSE |
| robust_up | BP | GO:0021536 | diencephalon development | 4/1235 | 30/10880 | 0.448154794921959 | 0.999997914989212 | 0.999997914989212 | SEMA5A/BAX/UQCRQ/SRD5A1 | 4 | FALSE | FALSE |
| robust_up | BP | GO:0030224 | monocyte differentiation | 4/1235 | 30/10880 | 0.448154794921959 | 0.999997914989212 | 0.999997914989212 | IL34/INPP5D/IRF7/CD74 | 4 | FALSE | FALSE |
| robust_up | BP | GO:0042908 | xenobiotic transport | 4/1235 | 30/10880 | 0.448154794921959 | 0.999997914989212 | 0.999997914989212 | ATRAID/ABCG2/OSCP1/SLC22A4 | 4 | FALSE | FALSE |
| robust_up | BP | GO:0043368 | positive T cell selection | 4/1235 | 30/10880 | 0.448154794921959 | 0.999997914989212 | 0.999997914989212 | SPN/PTPRC/CD74/LGALS1 | 4 | FALSE | FALSE |
| robust_up | BP | GO:0051180 | vitamin transport | 4/1235 | 30/10880 | 0.448154794921959 | 0.999997914989212 | 0.999997914989212 | APOA1/SLC2A11/ABCG2/SLC23A2 | 4 | FALSE | FALSE |
| robust_up | BP | GO:0065002 | intracellular protein transmembrane transport | 4/1235 | 30/10880 | 0.448154794921959 | 0.999997914989212 | 0.999997914989212 | SEC61A2/PEX1/PEX12/TRAM1L1 | 4 | FALSE | FALSE |
| robust_up | BP | GO:0070884 | regulation of calcineurin-NFAT signaling cascade | 4/1235 | 30/10880 | 0.448154794921959 | 0.999997914989212 | 0.999997914989212 | HOMER2/CAMTA1/CIB1/CHERP | 4 | FALSE | FALSE |
| robust_up | BP | GO:0106056 | regulation of calcineurin-mediated signaling | 4/1235 | 30/10880 | 0.448154794921959 | 0.999997914989212 | 0.999997914989212 | HOMER2/CAMTA1/CIB1/CHERP | 4 | FALSE | FALSE |
| robust_up | BP | GO:0106027 | neuron projection organization | 9/1235 | 73/10880 | 0.449741374494503 | 0.999997914989212 | 0.999997914989212 | CAMK2B/MAPRE3/SLC30A1/KIF1A/SRCIN1/ARHGAP33/ | 9 | FALSE | FALSE |
| robust_up | BP | GO:0030010 | establishment of cell polarity | 15/1235 | 125/10880 | 0.45073707601951 | 0.999997914989212 | 0.999997914989212 | JAM3/SKA2/BRSK1/TTC8/MAD2L1/PAK1/HDAC3/PHLDB[illegible] | 15 | FALSE | FALSE |
| robust_up | BP | GO:0007052 | mitotic spindle organization | 12/1235 | 99/10880 | 0.450759060359964 | 0.999997914989212 | 0.999997914989212 | MZT1/PARP3/DCTN6/PTPA/STMN1/WRAP73/RAE1/CEP[illegible] | 12 | FALSE | FALSE |
| robust_up | BP | GO:0002260 | lymphocyte homeostasis | 7/1235 | 56/10880 | 0.454223981677479 | 0.999997914989212 | 0.999997914989212 | BAX/WDR37/BAK1/MEF2C/GPAM/DOCK10/CD74 | 7 | FALSE | FALSE |
| robust_up | BP | GO:0008344 | adult locomotory behavior | 7/1235 | 56/10880 | 0.454223981677479 | 0.999997914989212 | 0.999997914989212 | RNF170/ATXN1/UCHL1/CCND2/SEZ6L/SLITRK6/SNCA | 7 | FALSE | FALSE |
| robust_up | BP | GO:0033059 | cellular pigmentation | 7/1235 | 56/10880 | 0.454223981677479 | 0.999997914989212 | 0.999997914989212 | KIF13A/TYRP1/BBS2/BLOC1S5/POMC/BLOC1S4/HPS4 | 7 | FALSE | FALSE |
| robust_up | BP | GO:0033555 | multicellular organismal response to stress | 7/1235 | 56/10880 | 0.454223981677479 | 0.999997914989212 | 0.999997914989212 | EXT1/VDAC3/ATAT1/NOS1/MDK/PENK/MEF2C | 7 | FALSE | FALSE |
| robust_up | BP | GO:0055006 | cardiac cell development | 10/1235 | 82/10880 | 0.455543641227202 | 0.999997914989212 | 0.999997914989212 | RGS2/NPPA/FHOD3/MYL2/RGS4/PAK1/INHBA/TBX5/CC | 10 | TRUE | FALSE |
| robust_up | BP | GO:0051962 | positive regulation of nervous system development | 23/1235 | 195/10880 | 0.455654293244902 | 0.999997914989212 | 0.999997914989212 | SEMA5A/CAMK2B/IL34/MAP6/GFAP/MME/IL1RAP/PLXN | 23 | FALSE | FALSE |
| robust_up | BP | GO:0051249 | regulation of lymphocyte activation | 38/1235 | 326/10880 | 0.456546890425898 | 0.999997914989212 | 0.999997914989212 | THY1/HMGB3/TNFRSF4/SPN/PARP3/TCF7/PRDM1/ADA[illegible] | 38 | FALSE | FALSE |
| robust_up | BP | GO:0006650 | glycerophospholipid metabolic process | 27/1235 | 230/10880 | 0.456901069529017 | 0.999997914989212 | 0.999997914989212 | GPCPD1/APOA1/DPM1/BPNT1/EFR3A/SLC44A3/DGKE/I[illegible] | 27 | FALSE | FALSE |
| robust_up | BP | GO:0050769 | positive regulation of neurogenesis | 20/1235 | 169/10880 | 0.457075399276833 | 0.999997914989212 | 0.999997914989212 | SEMA5A/CAMK2B/IL34/MAP6/GFAP/MME/PLXNC1/ATX | 20 | FALSE | FALSE |
| robust_up | BP | GO:0008406 | gonad development | 17/1235 | 143/10880 | 0.458441582712357 | 0.999997914989212 | 0.999997914989212 | BAX/IRX5/CCND1/GAS2/AGO4/WDR48/ESR1/SOD1/AC | 17 | FALSE | FALSE |
| robust_up | BP | GO:0019221 | cytokine-mediated signaling pathway | 39/1235 | 335/10880 | 0.458619862457021 | 0.999997914989212 | 0.999997914989212 | EXT1/APOA1/IL34/TNFRSF4/EDA2R/CXCL9/BBS2/STAT4 | 39 | FALSE | FALSE |
| robust_up | BP | GO:0000768 | syncytium formation by plasma membrane fusion | 5/1235 | 39/10880 | 0.458938781921038 | 0.999997914989212 | 0.999997914989212 | PTGFRN/CXCL9/DYRK1B/NOS1/TMEM182 | 5 | FALSE | FALSE |
| robust_up | BP | GO:0010257 | NADH dehydrogenase complex assembly | 5/1235 | 39/10880 | 0.458938781921038 | 0.999997914989212 | 0.999997914989212 | NDUFAF8/DMAC2/NDUFC2/NDUFAF6/NDUFS6 | 5 | FALSE | FALSE |
| robust_up | BP | GO:0021695 | cerebellar cortex development | 5/1235 | 39/10880 | 0.458938781921038 | 0.999997914989212 | 0.999997914989212 | TTLL1/MDK/SEZ6L/COQ8B/UQCRQ | 5 | FALSE | FALSE |
| robust_up | BP | GO:0032732 | positive regulation of interleukin-1 production | 5/1235 | 39/10880 | 0.458938781921038 | 0.999997914989212 | 0.999997914989212 | HSPB1/CASP1/CASP8/CARD8/NOD1 | 5 | FALSE | FALSE |
| robust_up | BP | GO:0032981 | mitochondrial respiratory chain complex I assembly | 5/1235 | 39/10880 | 0.458938781921038 | 0.999997914989212 | 0.999997914989212 | NDUFAF8/DMAC2/NDUFC2/NDUFAF6/NDUFS6 | 5 | FALSE | FALSE |
| robust_up | BP | GO:0042771 | intrinsic apoptotic signaling pathway in response to DN | 5/1235 | 39/10880 | 0.458938781921038 | 0.999997914989212 | 0.999997914989212 | RPS27L/MSH2/BBC3/CD74/SHISA5 | 5 | FALSE | FALSE |
| robust_up | BP | GO:0045778 | positive regulation of ossification | 5/1235 | 39/10880 | 0.458938781921038 | 0.999997914989212 | 0.999997914989212 | ISG15/ATRAID/ACVR2A/PTN/MEF2C | 5 | FALSE | FALSE |
| robust_up | BP | GO:0140253 | cell-cell fusion | 5/1235 | 39/10880 | 0.458938781921038 | 0.999997914989212 | 0.999997914989212 | PTGFRN/CXCL9/DYRK1B/NOS1/TMEM182 | 5 | FALSE | FALSE |
| robust_up | BP | GO:0045580 | regulation of T cell differentiation | 14/1235 | 117/10880 | 0.459680167817457 | 0.999997914989212 | 0.999997914989212 | TCF7/PRDM1/ADAM8/PTPRC/MDK/SOD1/SHB/SMARCE | 14 | FALSE | FALSE |
| robust_up | BP | GO:0006939 | smooth muscle contraction | 8/1235 | 65/10880 | 0.460871849009194 | 0.999997914989212 | 0.999997914989212 | MYOCD/RGS2/BBS2/TNNI3/SOD1/CHRM2/KIT/ITGA2 | 8 | FALSE | FALSE |
| robust_up | BP | GO:0045995 | regulation of embryonic development | 8/1235 | 65/10880 | 0.460871849009194 | 0.999997914989212 | 0.999997914989212 | TENM4/LAMA4/RUVBL1/MBIP/TFPT/TADA3/INO80C/CC | 8 | FALSE | FALSE |
| robust_up | BP | GO:0097061 | dendritic spine organization | 8/1235 | 65/10880 | 0.460871849009194 | 0.999997914989212 | 0.999997914989212 | CAMK2B/MAPRE3/SLC30A1/KIF1A/SRCIN1/ARHGAP33/ | 8 | FALSE | FALSE |
| robust_up | BP | GO:0001783 | B cell apoptotic process | 3/1235 | 22/10880 | 0.463224664173294 | 0.999997914989212 | 0.999997914989212 | BAX/BAK1/CD74 | 3 | FALSE | FALSE |
| robust_up | BP | GO:0001835 | blastocyst hatching | 3/1235 | 22/10880 | 0.463224664173294 | 0.999997914989212 | 0.999997914989212 | ARHGDIG/NECAB1/LPAR6 | 3 | FALSE | FALSE |
| robust_up | BP | GO:0002369 | T cell cytokine production | 3/1235 | 22/10880 | 0.463224664173294 | 0.999997914989212 | 0.999997914989212 | B2M/RSAD2/TRAF2 | 3 | FALSE | FALSE |
| robust_up | BP | GO:0002724 | regulation of T cell cytokine production | 3/1235 | 22/10880 | 0.463224664173294 | 0.999997914989212 | 0.999997914989212 | B2M/RSAD2/TRAF2 | 3 | FALSE | FALSE |
| robust_up | BP | GO:0006085 | acetyl-CoA biosynthetic process | 3/1235 | 22/10880 | 0.463224664173294 | 0.999997914989212 | 0.999997914989212 | PPCS/DLD/SIRT4 | 3 | FALSE | FALSE |
| robust_up | BP | GO:0007616 | long-term memory | 3/1235 | 22/10880 | 0.463224664173294 | 0.999997914989212 | 0.999997914989212 | CHST10/CCND2/CPEB3 | 3 | FALSE | FALSE |
| robust_up | BP | GO:0030150 | protein import into mitochondrial matrix | 3/1235 | 22/10880 | 0.463224664173294 | 0.999997914989212 | 0.999997914989212 | PAM16/GRPEL2/TOMM7 | 3 | FALSE | FALSE |
| robust_up | BP | GO:0033598 | mammary gland epithelial cell proliferation | 3/1235 | 22/10880 | 0.463224664173294 | 0.999997914989212 | 0.999997914989212 | BAX/CCND1/ESR1 | 3 | FALSE | FALSE |
| robust_up | BP | GO:0035188 | hatching | 3/1235 | 22/10880 | 0.463224664173294 | 0.999997914989212 | 0.999997914989212 | ARHGDIG/NECAB1/LPAR6 | 3 | FALSE | FALSE |
| robust_up | BP | GO:0035774 | positive regulation of insulin secretion involved in cellu | 3/1235 | 22/10880 | 0.463224664173294 | 0.999997914989212 | 0.999997914989212 | VSNL1/DYNLL1/GPR27 | 3 | FALSE | FALSE |
| robust_up | BP | GO:0042461 | photoreceptor cell development | 3/1235 | 22/10880 | 0.463224664173294 | 0.999997914989212 | 0.999997914989212 | THY1/PRDM1/IFT20 | 3 | FALSE | FALSE |
| robust_up | BP | GO:0044346 | fibroblast apoptotic process | 3/1235 | 22/10880 | 0.463224664173294 | 0.999997914989212 | 0.999997914989212 | BAK1/BBC3/CASP9 | 3 | FALSE | FALSE |
| robust_up | BP | GO:0048207 | vesicle targeting, rough ER to cis-Golgi | 3/1235 | 22/10880 | 0.463224664173294 | 0.999997914989212 | 0.999997914989212 | TRAPPC2/KLHL12/PDCD6 | 3 | FALSE | FALSE |
| robust_up | BP | GO:0048208 | COPII vesicle coating | 3/1235 | 22/10880 | 0.463224664173294 | 0.999997914989212 | 0.999997914989212 | TRAPPC2/KLHL12/PDCD6 | 3 | FALSE | FALSE |
| robust_up | BP | GO:0051291 | protein heterooligomerization | 3/1235 | 22/10880 | 0.463224664173294 | 0.999997914989212 | 0.999997914989212 | MCUR1/HSD17B8/CBR4 | 3 | FALSE | FALSE |
| robust_up | BP | GO:0051602 | response to electrical stimulus | 3/1235 | 22/10880 | 0.463224664173294 | 0.999997914989212 | 0.999997914989212 | GRM1/HNRNPD/KCNJ3 | 3 | FALSE | FALSE |
| robust_up | BP | GO:0070129 | regulation of mitochondrial translation | 3/1235 | 22/10880 | 0.463224664173294 | 0.999997914989212 | 0.999997914989212 | UQCC2/COA3/C1QBP | 3 | FALSE | FALSE |
| robust_up | BP | GO:0071684 | organism emergence from protective structure | 3/1235 | 22/10880 | 0.463224664173294 | 0.999997914989212 | 0.999997914989212 | ARHGDIG/NECAB1/LPAR6 | 3 | FALSE | FALSE |
| robust_up | BP | GO:0090314 | positive regulation of protein targeting to membrane | 3/1235 | 22/10880 | 0.463224664173294 | 0.999997914989212 | 0.999997914989212 | PAK1/MIEF2/CIB1 | 3 | FALSE | FALSE |
| robust_up | BP | GO:0141162 | negative regulation of cAMP/PKA signal transduction | 3/1235 | 22/10880 | 0.463224664173294 | 0.999997914989212 | 0.999997914989212 | PDE1C/PKIA/PRKAR2B | 3 | FALSE | FALSE |
| robust_up | BP | GO:1901661 | quinone metabolic process | 3/1235 | 22/10880 | 0.463224664173294 | 0.999997914989212 | 0.999997914989212 | RTN4IP1/COQ8B/COQ4 | 3 | FALSE | FALSE |
| robust_up | BP | GO:1903599 | positive regulation of autophagy of mitochondrion | 3/1235 | 22/10880 | 0.463224664173294 | 0.999997914989212 | 0.999997914989212 | CAMKK2/OMA1/TOMM7 | 3 | FALSE | FALSE |
| robust_up | BP | GO:1905144 | response to acetylcholine | 3/1235 | 22/10880 | 0.463224664173294 | 0.999997914989212 | 0.999997914989212 | LY6E/CHRM2/AGRN | 3 | FALSE | FALSE |
| robust_up | BP | GO:0051606 | detection of stimulus | 12/1235 | 100/10880 | 0.465156190943189 | 0.999997914989212 | 0.999997914989212 | UNC119/PLEKHB1/FECH/HPN/SEMA5B/PKD1L2/PAK1/P[illegible] | 12 | FALSE | FALSE |
| robust_up | BP | GO:0098662 | inorganic cation transmembrane transport | 55/1235 | 476/10880 | 0.465511723744555 | 0.999997914989212 | 0.999997914989212 | SCN2B/BAX/NPPA/SLC25A27/COX7A2L/THY1/ORAI3/N | 55 | TRUE | FALSE |
| robust_up | BP | GO:0007610 | behavior | 47/1235 | 406/10880 | 0.466114824319451 | 0.999997914989212 | 0.999997914989212 | EXT1/DDO/GRM1/HPRT1/ARRDC3/BRSK1/CRBN/BBS2/V | 47 | FALSE | FALSE |

| set | ONTOLOGY | ID | Description | GeneRatio | BgRatio | pvalue | p.adjust | qvalue | geneID | Count | contains_NPPA | contains_NPPB |
|---|---|---|---|---|---|---|---|---|---|---|---|---|
| robust_up | BP | GO:0001910 | regulation of leukocyte mediated cytotoxicity | 6/1235 | 48/10880 | 0.466970349190201 | 0.999997914989212 | 0.999997914989212 | INPP5D/PTPRC/B2M/POMC/HLA-B/KLRD1 | 6 | FALSE | FALSE |
| robust_up | BP | GO:0030593 | neutrophil chemotaxis | 6/1235 | 48/10880 | 0.466970349190201 | 0.999997914989212 | 0.999997914989212 | JAM3/JAML/CXCL9/C1QBP/MDK/CD74 | 6 | FALSE | FALSE |
| robust_up | BP | GO:0048002 | antigen processing and presentation of peptide antigen | 6/1235 | 48/10880 | 0.466970349190201 | 0.999997914989212 | 0.999997914989212 | B2M/HLA-DMB/LGMN/HLA-B/CD74/HLA-DOA | 6 | FALSE | FALSE |
| robust_up | BP | GO:0050657 | nucleic acid transport | 17/1235 | 144/10880 | 0.470449093075067 | 0.999997914989212 | 0.999997914989212 | NUP43/PABPN1/NUP37/RANBP17/SNUPN/DDX39B/CHT | 17 | FALSE | FALSE |
| robust_up | BP | GO:0050658 | RNA transport | 17/1235 | 144/10880 | 0.470449093075067 | 0.999997914989212 | 0.999997914989212 | NUP43/PABPN1/NUP37/RANBP17/SNUPN/DDX39B/CHT | 17 | FALSE | FALSE |
| robust_up | BP | GO:0007163 | establishment or maintenance of cell polarity | 21/1235 | 179/10880 | 0.470980968356825 | 0.999997914989212 | 0.999997914989212 | JAM3/SKA2/BRSK1/SPN/TTC8/RHOBTB1/MAD2L1/DLG2/ | 21 | FALSE | FALSE |
| robust_up | BP | GO:0046394 | carboxylic acid biosynthetic process | 25/1235 | 214/10880 | 0.471148410197409 | 0.999997914989212 | 0.999997914989212 | PYCR2/HSD17B12/EHHADH/ALDH18A1/GATM/PSPH/OS | 25 | FALSE | FALSE |
| robust_up | BP | GO:0006942 | regulation of striated muscle contraction | 10/1235 | 83/10880 | 0.471362099931943 | 0.999997914989212 | 0.999997914989212 | RGS2/NPPA/MYL2/TNNI3/TNNI1/SUMO1/NOS1/TNNI3K | 10 | TRUE | FALSE |
| robust_up | BP | GO:0051251 | positive regulation of lymphocyte activation | 26/1235 | 223/10880 | 0.473569906699863 | 0.999997914989212 | 0.999997914989212 | THY1/TNFRSF4/SPN/ADAM8/INPP5D/PTPRC/MDK/B2M/ | 26 | FALSE | FALSE |
| robust_up | BP | GO:0090257 | regulation of muscle system process | 22/1235 | 188/10880 | 0.473678632179066 | 0.999997914989212 | 0.999997914989212 | MYOCD/RGS2/CAMK2B/NPPA/MYL2/TNNI3/TNNI1/SUM | 22 | TRUE | FALSE |
| robust_up | BP | GO:0000731 | DNA synthesis involved in DNA repair | 4/1235 | 31/10880 | 0.474246701127888 | 0.999997914989212 | 0.999997914989212 | POLI/RCHY1/PRIMPOL/PARP10 | 4 | FALSE | FALSE |
| robust_up | BP | GO:0006622 | protein targeting to lysosome | 4/1235 | 31/10880 | 0.474246701127888 | 0.999997914989212 | 0.999997914989212 | SORL1/NAGPA/CLU/GGA3 | 4 | FALSE | FALSE |
| robust_up | BP | GO:0006891 | intra-Golgi vesicle-mediated transport | 4/1235 | 31/10880 | 0.474246701127888 | 0.999997914989212 | 0.999997914989212 | COPZ2/GABARAPL2/COG6/COG7 | 4 | FALSE | FALSE |
| robust_up | BP | GO:0007031 | peroxisome organization | 4/1235 | 31/10880 | 0.474246701127888 | 0.999997914989212 | 0.999997914989212 | PEX19/PEX1/PEX3/PEX12 | 4 | FALSE | FALSE |
| robust_up | BP | GO:0007595 | lactation | 4/1235 | 31/10880 | 0.474246701127888 | 0.999997914989212 | 0.999997914989212 | CCND1/APLN/OAS2/SLC22A4 | 4 | FALSE | FALSE |
| robust_up | BP | GO:0010830 | regulation of myotube differentiation | 4/1235 | 31/10880 | 0.474246701127888 | 0.999997914989212 | 0.999997914989212 | HDAC9/MYOCD/CYP26B1/BHLHE41 | 4 | FALSE | FALSE |
| robust_up | BP | GO:0043403 | skeletal muscle tissue regeneration | 4/1235 | 31/10880 | 0.474246701127888 | 0.999997914989212 | 0.999997914989212 | PTGFRN/TMEM182/FZD7/HDGFL2 | 4 | FALSE | FALSE |
| robust_up | BP | GO:0070316 | regulation of G0 to G1 transition | 4/1235 | 31/10880 | 0.474246701127888 | 0.999997914989212 | 0.999997914989212 | RHNO1/SMARCE1/BRD7/ZNHIT1 | 4 | FALSE | FALSE |
| robust_up | BP | GO:1900271 | regulation of long-term synaptic potentiation | 4/1235 | 31/10880 | 0.474246701127888 | 0.999997914989212 | 0.999997914989212 | MME/C22orf39/PTN/LGMN | 4 | FALSE | FALSE |
| robust_up | BP | GO:0006163 | purine nucleotide metabolic process | 39/1235 | 337/10880 | 0.474431377376249 | 0.999997914989212 | 0.999997914989212 | NPPA/HPRT1/BPNT1/NDUFB8/DNPH1/NDUFV3/NMNAT | 39 | TRUE | FALSE |
| robust_up | BP | GO:0097237 | cellular response to toxic substance | 11/1235 | 92/10880 | 0.475655484174196 | 0.999997914989212 | 0.999997914989212 | PXDNL/IPCEF1/SOD1/ADH5/SESN2/PRDX3/SOD3/MGST3 | 11 | FALSE | FALSE |
| robust_up | BP | GO:0051960 | regulation of nervous system development | 36/1235 | 311/10880 | 0.476882488772926 | 0.999997914989212 | 0.999997914989212 | SEMA5A/SORL1/CAMK2B/THY1/IL34/MAP6/GFAP/MME | 36 | FALSE | FALSE |
| robust_up | BP | GO:0071496 | cellular response to external stimulus | 8/1235 | 66/10880 | 0.478631485998285 | 0.999997914989212 | 0.999997914989212 | NPPA/CRADD/HDAC3/GADD45A/CASP1/CASP8/BAK1/IT | 8 | TRUE | FALSE |
| robust_up | BP | GO:0050921 | positive regulation of chemotaxis | 12/1235 | 101/10880 | 0.479497498919245 | 0.999997914989212 | 0.999997914989212 | SEMA5A/HSPB1/IL34/SMOC2/C1QBP/MDK/F3/VEGFC/P | 12 | FALSE | FALSE |
| robust_up | BP | GO:0002711 | positive regulation of T cell mediated immunity | 5/1235 | 40/10880 | 0.481833043993681 | 0.999997914989212 | 0.999997914989212 | PTPRC/B2M/RSAD2/TRAF2/HLA-B | 5 | FALSE | FALSE |
| robust_up | BP | GO:0003254 | regulation of membrane depolarization | 5/1235 | 40/10880 | 0.481833043993681 | 0.999997914989212 | 0.999997914989212 | SCN2B/CLCN2/IFI6/B2M/TBX5 | 5 | FALSE | FALSE |
| robust_up | BP | GO:0006949 | syncytium formation | 5/1235 | 40/10880 | 0.481833043993681 | 0.999997914989212 | 0.999997914989212 | PTGFRN/CXCL9/DYRK1B/NOS1/TMEM182 | 5 | FALSE | FALSE |
| robust_up | BP | GO:0045132 | meiotic chromosome segregation | 5/1235 | 40/10880 | 0.481833043993681 | 0.999997914989212 | 0.999997914989212 | SKA2/AGO4/SIRT7/MAEL/MCMDC2 | 5 | FALSE | FALSE |
| robust_up | BP | GO:0060350 | endochondral bone morphogenesis | 5/1235 | 40/10880 | 0.481833043993681 | 0.999997914989212 | 0.999997914989212 | EXT1/FGFR3/MEF2C/IFT80/COL27A1 | 5 | FALSE | FALSE |
| robust_up | BP | GO:0061082 | myeloid leukocyte cytokine production | 5/1235 | 40/10880 | 0.481833043993681 | 0.999997914989212 | 0.999997914989212 | NLRX1/CUEDC2/KIT/NOD1/CD74 | 5 | FALSE | FALSE |
| robust_up | BP | GO:0090181 | regulation of cholesterol metabolic process | 5/1235 | 40/10880 | 0.481833043993681 | 0.999997914989212 | 0.999997914989212 | APOA1/FGF1/LMF1/ARV1/EPHX2 | 5 | FALSE | FALSE |
| robust_up | BP | GO:0000086 | G2/M transition of mitotic cell cycle | 13/1235 | 110/10880 | 0.482976574377051 | 0.999997914989212 | 0.999997914989212 | CCND1/BRSK1/PKIA/CDC25A/IER3/SYF2/CDK5RAP3/IN | 13 | FALSE | FALSE |
| robust_up | BP | GO:0050792 | regulation of viral process | 13/1235 | 110/10880 | 0.482976574377051 | 0.999997914989212 | 0.999997914989212 | MDFIC/PPIE/ISG15/OAS3/OAS1/OAS2/IFIT1/MX1/IFIH1/ | 13 | FALSE | FALSE |
| robust_up | BP | GO:0051492 | regulation of stress fiber assembly | 9/1235 | 75/10880 | 0.483145953493678 | 0.999997914989212 | 0.999997914989212 | APOA1/FHOD3/TTC8/EVL/PAK1/STMN1/PHLDB2/CGNL1 | 9 | FALSE | FALSE |
| robust_up | BP | GO:0002093 | auditory receptor cell morphogenesis | 2/1235 | 14/10880 | 0.483164861662893 | 0.999997914989212 | 0.999997914989212 | SOD1/SLITRK6 | 2 | FALSE | FALSE |
| robust_up | BP | GO:0006206 | pyrimidine nucleobase metabolic process | 2/1235 | 14/10880 | 0.483164861662893 | 0.999997914989212 | 0.999997914989212 | TYMP/DHODH | 2 | FALSE | FALSE |
| robust_up | BP | GO:0006309 | apoptotic DNA fragmentation | 2/1235 | 14/10880 | 0.483164861662893 | 0.999997914989212 | 0.999997914989212 | BAX/NMNAT1 | 2 | FALSE | FALSE |
| robust_up | BP | GO:0006555 | methionine metabolic process | 2/1235 | 14/10880 | 0.483164861662893 | 0.999997914989212 | 0.999997914989212 | SMS/MTAP | 2 | FALSE | FALSE |
| robust_up | BP | GO:0006706 | steroid catabolic process | 2/1235 | 14/10880 | 0.483164861662893 | 0.999997914989212 | 0.999997914989212 | HSD11B1/SRD5A1 | 2 | FALSE | FALSE |
| robust_up | BP | GO:0006925 | inflammatory cell apoptotic process | 2/1235 | 14/10880 | 0.483164861662893 | 0.999997914989212 | 0.999997914989212 | IRF7/MEF2C | 2 | FALSE | FALSE |
| robust_up | BP | GO:0009148 | pyrimidine nucleoside triphosphate biosynthetic process | 2/1235 | 14/10880 | 0.483164861662893 | 0.999997914989212 | 0.999997914989212 | CMPK2/NME5 | 2 | FALSE | FALSE |
| robust_up | BP | GO:0009151 | purine deoxyribonucleotide metabolic process | 2/1235 | 14/10880 | 0.483164861662893 | 0.999997914989212 | 0.999997914989212 | DNPH1/GUK1 | 2 | FALSE | FALSE |
| robust_up | BP | GO:0009713 | catechol-containing compound biosynthetic process | 2/1235 | 14/10880 | 0.483164861662893 | 0.999997914989212 | 0.999997914989212 | HAND2/SNCA | 2 | FALSE | FALSE |
| robust_up | BP | GO:0015701 | bicarbonate transport | 2/1235 | 14/10880 | 0.483164861662893 | 0.999997914989212 | 0.999997914989212 | CYB5RL/SLC26A6 | 2 | FALSE | FALSE |
| robust_up | BP | GO:0016558 | protein import into peroxisome matrix | 2/1235 | 14/10880 | 0.483164861662893 | 0.999997914989212 | 0.999997914989212 | PEX1/PEX12 | 2 | FALSE | FALSE |
| robust_up | BP | GO:0018126 | protein hydroxylation | 2/1235 | 14/10880 | 0.483164861662893 | 0.999997914989212 | 0.999997914989212 | VIPAS39/P3H3 | 2 | FALSE | FALSE |
| robust_up | BP | GO:0019433 | triglyceride catabolic process | 2/1235 | 14/10880 | 0.483164861662893 | 0.999997914989212 | 0.999997914989212 | SORL1/PNPLA4 | 2 | FALSE | FALSE |
| robust_up | BP | GO:0019885 | antigen processing and presentation of endogenous pep | 2/1235 | 14/10880 | 0.483164861662893 | 0.999997914989212 | 0.999997914989212 | B2M/HLA-B | 2 | FALSE | FALSE |
| robust_up | BP | GO:0030033 | microvillus assembly | 2/1235 | 14/10880 | 0.483164861662893 | 0.999997914989212 | 0.999997914989212 | RAPGEF6/FSCN1 | 2 | FALSE | FALSE |
| robust_up | BP | GO:0031571 | mitotic G1 DNA damage checkpoint signaling | 2/1235 | 14/10880 | 0.483164861662893 | 0.999997914989212 | 0.999997914989212 | CCND1/RPS27L | 2 | FALSE | FALSE |
| robust_up | BP | GO:0032253 | dense core granule localization | 2/1235 | 14/10880 | 0.483164861662893 | 0.999997914989212 | 0.999997914989212 | CADPS/KIF1A | 2 | FALSE | FALSE |
| robust_up | BP | GO:0032530 | regulation of microvillus organization | 2/1235 | 14/10880 | 0.483164861662893 | 0.999997914989212 | 0.999997914989212 | RAPGEF6/FSCN1 | 2 | FALSE | FALSE |
| robust_up | BP | GO:0033081 | regulation of T cell differentiation in thymus | 2/1235 | 14/10880 | 0.483164861662893 | 0.999997914989212 | 0.999997914989212 | ADAM8/SOD1 | 2 | FALSE | FALSE |
| robust_up | BP | GO:0033238 | regulation of amine metabolic process | 2/1235 | 14/10880 | 0.483164861662893 | 0.999997914989212 | 0.999997914989212 | HPRT1/SNCA | 2 | FALSE | FALSE |
| robust_up | BP | GO:0034122 | negative regulation of toll-like receptor signaling pathwa | 2/1235 | 14/10880 | 0.483164861662893 | 0.999997914989212 | 0.999997914989212 | SARM1/LRRC14 | 2 | FALSE | FALSE |
| robust_up | BP | GO:0035338 | long-chain fatty-acyl-CoA biosynthetic process | 2/1235 | 14/10880 | 0.483164861662893 | 0.999997914989212 | 0.999997914989212 | HSD17B12/ACSL6 | 2 | FALSE | FALSE |
| robust_up | BP | GO:0035542 | regulation of SNARE complex assembly | 2/1235 | 14/10880 | 0.483164861662893 | 0.999997914989212 | 0.999997914989212 | VPS8/SNCA | 2 | FALSE | FALSE |
| robust_up | BP | GO:0042423 | catecholamine biosynthetic process | 2/1235 | 14/10880 | 0.483164861662893 | 0.999997914989212 | 0.999997914989212 | HAND2/SNCA | 2 | FALSE | FALSE |
| robust_up | BP | GO:0042430 | indole-containing compound metabolic process | 2/1235 | 14/10880 | 0.483164861662893 | 0.999997914989212 | 0.999997914989212 | QPRT/SRD5A1 | 2 | FALSE | FALSE |
| robust_up | BP | GO:0043217 | myelin maintenance | 2/1235 | 14/10880 | 0.483164861662893 | 0.999997914989212 | 0.999997914989212 | SOD1/CLU | 2 | FALSE | FALSE |
| robust_up | BP | GO:0044743 | protein transmembrane import into intracellular organe | 2/1235 | 14/10880 | 0.483164861662893 | 0.999997914989212 | 0.999997914989212 | PEX1/PEX12 | 2 | FALSE | FALSE |
| robust_up | BP | GO:0045684 | positive regulation of epidermis development | 2/1235 | 14/10880 | 0.483164861662893 | 0.999997914989212 | 0.999997914989212 | SFRP4/TMEM79 | 2 | FALSE | FALSE |

| set | ONTOLOGY | ID | Description | GeneRatio | BgRatio | pvalue | p.adjust | qvalue | geneID | Count | contains_NPPA | contains_NPPB |
|---|---|---|---|---|---|---|---|---|---|---|---|---|
| robust_up | BP | GO:0048485 | sympathetic nervous system development | 2/1235 | 14/10880 | 0.483164861662893 | 0.999997914989212 | 0.999997914989212 | HAND2/GFRA3 | 2 | FALSE | FALSE |
| robust_up | BP | GO:0051299 | centrosome separation | 2/1235 | 14/10880 | 0.483164861662893 | 0.999997914989212 | 0.999997914989212 | NSFL1C/CNTROB | 2 | FALSE | FALSE |
| robust_up | BP | GO:0060973 | cell migration involved in heart development | 2/1235 | 14/10880 | 0.483164861662893 | 0.999997914989212 | 0.999997914989212 | HAND2/TBX5 | 2 | FALSE | FALSE |
| robust_up | BP | GO:0060977 | coronary vasculature morphogenesis | 2/1235 | 14/10880 | 0.483164861662893 | 0.999997914989212 | 0.999997914989212 | HAND2/TBX5 | 2 | FALSE | FALSE |
| robust_up | BP | GO:0070234 | positive regulation of T cell apoptotic process | 2/1235 | 14/10880 | 0.483164861662893 | 0.999997914989212 | 0.999997914989212 | ADAM8/BBC3 | 2 | FALSE | FALSE |
| robust_up | BP | GO:0072393 | microtubule anchoring at microtubule organizing center | 2/1235 | 14/10880 | 0.483164861662893 | 0.999997914989212 | 0.999997914989212 | BICD1/CEP19 | 2 | FALSE | FALSE |
| robust_up | BP | GO:0086069 | bundle of His cell to Purkinje myocyte communication | 2/1235 | 14/10880 | 0.483164861662893 | 0.999997914989212 | 0.999997914989212 | TNNI3K/TBX5 | 2 | FALSE | FALSE |
| robust_up | BP | GO:0090231 | regulation of spindle checkpoint | 2/1235 | 14/10880 | 0.483164861662893 | 0.999997914989212 | 0.999997914989212 | MAD2L1/CCNB1 | 2 | FALSE | FALSE |
| robust_up | BP | GO:0097186 | amelogenesis | 2/1235 | 14/10880 | 0.483164861662893 | 0.999997914989212 | 0.999997914989212 | CNNM4/ITGB6 | 2 | FALSE | FALSE |
| robust_up | BP | GO:1900273 | positive regulation of long-term synaptic potentiation | 2/1235 | 14/10880 | 0.483164861662893 | 0.999997914989212 | 0.999997914989212 | MME/LGMN | 2 | FALSE | FALSE |
| robust_up | BP | GO:1902307 | positive regulation of sodium ion transmembrane transp | 2/1235 | 14/10880 | 0.483164861662893 | 0.999997914989212 | 0.999997914989212 | NOS1/FXYD1 | 2 | FALSE | FALSE |
| robust_up | BP | GO:1903427 | negative regulation of reactive oxygen species biosynthe | 2/1235 | 14/10880 | 0.483164861662893 | 0.999997914989212 | 0.999997914989212 | MPV17L/NDUFC2 | 2 | FALSE | FALSE |
| robust_up | BP | GO:1905063 | regulation of vascular associated smooth muscle cell diff | 2/1235 | 14/10880 | 0.483164861662893 | 0.999997914989212 | 0.999997914989212 | EFEMP2/KIT | 2 | FALSE | FALSE |
| robust_up | BP | GO:2000232 | regulation of rRNA processing | 2/1235 | 14/10880 | 0.483164861662893 | 0.999997914989212 | 0.999997914989212 | METTL18/SIRT7 | 2 | FALSE | FALSE |
| robust_up | BP | GO:0007600 | sensory perception | 27/1235 | 233/10880 | 0.485362457703266 | 0.999997914989212 | 0.999997914989212 | UNC119/GRM1/IRX5/BBS10/GJA3/BBS2/TTC8/HPN/MM | 27 | FALSE | FALSE |
| robust_up | BP | GO:0048738 | cardiac muscle tissue development | 23/1235 | 198/10880 | 0.486504164666574 | 0.999997914989212 | 0.999997914989212 | MYOCD/RGS2/NPPA/FHOD3/MYL2/TNNI3/TNNI1/ACAD | 23 | TRUE | FALSE |
| robust_up | BP | GO:0001708 | cell fate specification | 6/1235 | 49/10880 | 0.487613309968575 | 0.999997914989212 | 0.999997914989212 | MYL2/TENM4/MTA3/FZD7/MTA1/TBX5 | 6 | FALSE | FALSE |
| robust_up | BP | GO:0045815 | transcription initiation-coupled chromatin remodeling | 6/1235 | 49/10880 | 0.487613309968575 | 0.999997914989212 | 0.999997914989212 | MYOCD/SIRT7/MEN1/BRD7/USP21/ZNHIT1 | 6 | FALSE | FALSE |
| robust_up | BP | GO:0099518 | vesicle cytoskeletal trafficking | 6/1235 | 49/10880 | 0.487613309968575 | 0.999997914989212 | 0.999997914989212 | KIF13A/AP3M2/BLOC1S5/KIF1A/BLOC1S4/TRAK1 | 6 | FALSE | FALSE |
| robust_up | BP | GO:0006836 | neurotransmitter transport | 15/1235 | 128/10880 | 0.489091370665978 | 0.999997914989212 | 0.999997914989212 | CADPS/BRSK1/SNPH/GFAP/LIN7B/EFR3A/SLC6A13/NOS | 15 | FALSE | FALSE |
| robust_up | BP | GO:0016053 | organic acid biosynthetic process | 25/1235 | 216/10880 | 0.490837346894435 | 0.999997914989212 | 0.999997914989212 | PYCR2/HSD17B12/EHHADH/ALDH18A1/GATM/PSPH/OS | 25 | FALSE | FALSE |
| robust_up | BP | GO:0002520 | immune system development | 16/1235 | 137/10880 | 0.491814935882575 | 0.999997914989212 | 0.999997914989212 | UNG/PARP3/LRRC17/PTPRC/SOD1/KMT5C/MSH2/COA5/ | 16 | FALSE | FALSE |
| robust_up | BP | GO:0002709 | regulation of T cell mediated immunity | 7/1235 | 58/10880 | 0.492295165284329 | 0.999997914989212 | 0.999997914989212 | SPN/PTPRC/B2M/RSAD2/TRAF2/HLA-B/KLRD1 | 7 | FALSE | FALSE |
| robust_up | BP | GO:0006809 | nitric oxide biosynthetic process | 7/1235 | 58/10880 | 0.492295165284329 | 0.999997914989212 | 0.999997914989212 | DYNLL1/CYB5B/NOS1/DDAH2/ESR1/CLU/ACVR2A | 7 | FALSE | FALSE |
| robust_up | BP | GO:0009308 | amine metabolic process | 7/1235 | 58/10880 | 0.492295165284329 | 0.999997914989212 | 0.999997914989212 | ODC1/HPRT1/OAZ2/SMS/HAND2/SNCA/AZIN2 | 7 | FALSE | FALSE |
| robust_up | BP | GO:0032755 | positive regulation of interleukin-6 production | 7/1235 | 58/10880 | 0.492295165284329 | 0.999997914989212 | 0.999997914989212 | IL1RAP/AKIRIN2/SETD4/IFIH1/ARHGEF2/NOD1/CD74 | 7 | FALSE | FALSE |
| robust_up | BP | GO:0006353 | DNA-templated transcription termination | 3/1235 | 23/10880 | 0.493611260197185 | 0.999997914989212 | 0.999997914989212 | TTF2/MTERF1/SMN1 | 3 | FALSE | FALSE |
| robust_up | BP | GO:0006488 | dolichol-linked oligosaccharide biosynthetic process | 3/1235 | 23/10880 | 0.493611260197185 | 0.999997914989212 | 0.999997914989212 | DPM1/ALG14/ALG6 | 3 | FALSE | FALSE |
| robust_up | BP | GO:0010165 | response to X-ray | 3/1235 | 23/10880 | 0.493611260197185 | 0.999997914989212 | 0.999997914989212 | CCND1/CCND2/MSH2 | 3 | FALSE | FALSE |
| robust_up | BP | GO:0032469 | endoplasmic reticulum calcium ion homeostasis | 3/1235 | 23/10880 | 0.493611260197185 | 0.999997914989212 | 0.999997914989212 | BAX/KCTD17/BAK1 | 3 | FALSE | FALSE |
| robust_up | BP | GO:0035024 | negative regulation of Rho protein signal transduction | 3/1235 | 23/10880 | 0.493611260197185 | 0.999997914989212 | 0.999997914989212 | CCDC125/STMN1/KCTD13 | 3 | FALSE | FALSE |
| robust_up | BP | GO:0035456 | response to interferon-beta | 3/1235 | 23/10880 | 0.493611260197185 | 0.999997914989212 | 0.999997914989212 | XAF1/OAS1/CAMK2A | 3 | FALSE | FALSE |
| robust_up | BP | GO:0055023 | positive regulation of cardiac muscle tissue growth | 3/1235 | 23/10880 | 0.493611260197185 | 0.999997914989212 | 0.999997914989212 | MEF2C/TBX5/CCNB1 | 3 | FALSE | FALSE |
| robust_up | BP | GO:0055090 | acylglycerol homeostasis | 3/1235 | 23/10880 | 0.493611260197185 | 0.999997914989212 | 0.999997914989212 | APOA1/SLC25A27/SESN2 | 3 | FALSE | FALSE |
| robust_up | BP | GO:0070328 | triglyceride homeostasis | 3/1235 | 23/10880 | 0.493611260197185 | 0.999997914989212 | 0.999997914989212 | APOA1/SLC25A27/SESN2 | 3 | FALSE | FALSE |
| robust_up | BP | GO:0086013 | membrane repolarization during cardiac muscle cell acti | 3/1235 | 23/10880 | 0.493611260197185 | 0.999997914989212 | 0.999997914989212 | SCN2B/NOS1/KCNJ3 | 3 | FALSE | FALSE |
| robust_up | BP | GO:0090659 | walking behavior | 3/1235 | 23/10880 | 0.493611260197185 | 0.999997914989212 | 0.999997914989212 | RNF170/BORCS7/UCHL1 | 3 | FALSE | FALSE |
| robust_up | BP | GO:0098926 | postsynaptic signal transduction | 3/1235 | 23/10880 | 0.493611260197185 | 0.999997914989212 | 0.999997914989212 | LY6E/CHRM2/AGRN | 3 | FALSE | FALSE |
| robust_up | BP | GO:1905332 | positive regulation of morphogenesis of an epithelium | 3/1235 | 23/10880 | 0.493611260197185 | 0.999997914989212 | 0.999997914989212 | MAGED1/ITGAX/MDK | 3 | FALSE | FALSE |
| robust_up | BP | GO:0006865 | amino acid transport | 12/1235 | 102/10880 | 0.493765571035747 | 0.999997914989212 | 0.999997914989212 | SFXN5/RGS2/GRM1/GFAP/SLC6A13/RGS4/SLC43A2/SLC[illegible] | 12 | FALSE | FALSE |
| robust_up | BP | GO:1905039 | carboxylic acid transmembrane transport | 12/1235 | 102/10880 | 0.493765571035747 | 0.999997914989212 | 0.999997914989212 | RGS2/GRM1/SLC16A9/GFAP/SLC6A13/SLC16A14/SLC25A | 12 | FALSE | FALSE |
| robust_up | BP | GO:0002683 | negative regulation of immune system process | 42/1235 | 366/10880 | 0.494948893470737 | 0.999997914989212 | 0.999997914989212 | NLRX1/APOA1/PCBP2/THY1/HMGB3/SPN/PARP3/GBP1/ | 42 | FALSE | FALSE |
| robust_up | BP | GO:0043271 | negative regulation of monoatomic ion transport | 8/1235 | 67/10880 | 0.496244041329497 | 0.999997914989212 | 0.999997914989212 | CRBN/SUMO1/NOS1/RGS4/SLC30A1/B2M/GABRE/BIN1 | 8 | FALSE | FALSE |
| robust_up | BP | GO:0032640 | tumor necrosis factor production | 13/1235 | 111/10880 | 0.496652299547668 | 0.999997914989212 | 0.999997914989212 | HSPB1/SPN/OAS3/PTPRC/OAS1/OAS2/CLU/HDAC3/POM | 13 | FALSE | FALSE |
| robust_up | BP | GO:0032680 | regulation of tumor necrosis factor production | 13/1235 | 111/10880 | 0.496652299547668 | 0.999997914989212 | 0.999997914989212 | HSPB1/SPN/OAS3/PTPRC/OAS1/OAS2/CLU/HDAC3/POM | 13 | FALSE | FALSE |
| robust_up | BP | GO:0051301 | cell division | 54/1235 | 472/10880 | 0.497587204487953 | 0.999997914989212 | 0.999997914989212 | KIF13A/NEK1/VRK1/UNC119/EXT1/CCND1/SKA2/NUP4 | 54 | FALSE | FALSE |
| robust_up | BP | GO:0044839 | cell cycle G2/M phase transition | 14/1235 | 120/10880 | 0.499309849737031 | 0.999997914989212 | 0.999997914989212 | CCND1/BRSK1/PKIA/CDC25A/IER3/SYF2/CDK5RAP3/IN | 14 | FALSE | FALSE |
| robust_up | BP | GO:0055013 | cardiac muscle cell development | 9/1235 | 76/10880 | 0.499671280859215 | 0.999997914989212 | 0.999997914989212 | RGS2/NPPA/FHOD3/MYL2/RGS4/PAK1/TBX5/CCNB1/CO | 9 | TRUE | FALSE |
| robust_up | BP | GO:0002269 | leukocyte activation involved in inflammatory response | 4/1235 | 32/10880 | 0.499856403702672 | 0.999997914989212 | 0.999997914989212 | PTPRC/CLU/IFNGR2/SNCA | 4 | FALSE | FALSE |
| robust_up | BP | GO:0006479 | protein methylation | 4/1235 | 32/10880 | 0.499856403702672 | 0.999997914989212 | 0.999997914989212 | PRMT2/METTL18/PRMT1/EEF1AKMT2 | 4 | FALSE | FALSE |
| robust_up | BP | GO:0008213 | protein alkylation | 4/1235 | 32/10880 | 0.499856403702672 | 0.999997914989212 | 0.999997914989212 | PRMT2/METTL18/PRMT1/EEF1AKMT2 | 4 | FALSE | FALSE |
| robust_up | BP | GO:0009167 | purine ribonucleoside monophosphate metabolic proces | 4/1235 | 32/10880 | 0.499856403702672 | 0.999997914989212 | 0.999997914989212 | HPRT1/DLG2/GUK1/NT5E | 4 | FALSE | FALSE |
| robust_up | BP | GO:0045023 | G0 to G1 transition | 4/1235 | 32/10880 | 0.499856403702672 | 0.999997914989212 | 0.999997914989212 | RHNO1/SMARCE1/BRD7/ZNHIT1 | 4 | FALSE | FALSE |
| robust_up | BP | GO:0060986 | endocrine hormone secretion | 4/1235 | 32/10880 | 0.499856403702672 | 0.999997914989212 | 0.999997914989212 | APLN/POMC/CRY2/INHBA | 4 | FALSE | FALSE |
| robust_up | BP | GO:0062125 | regulation of mitochondrial gene expression | 4/1235 | 32/10880 | 0.499856403702672 | 0.999997914989212 | 0.999997914989212 | UQCC2/COA3/C1QBP/CHCHD10 | 4 | FALSE | FALSE |
| robust_up | BP | GO:0071539 | protein localization to centrosome | 4/1235 | 32/10880 | 0.499856403702672 | 0.999997914989212 | 0.999997914989212 | BICD1/KIAA0753/CEP192/NSFL1C | 4 | FALSE | FALSE |
| robust_up | BP | GO:0141161 | regulation of cAMP/PKA signal transduction | 4/1235 | 32/10880 | 0.499856403702672 | 0.999997914989212 | 0.999997914989212 | PDE1C/PKIA/PRKAR2B/SESN2 | 4 | FALSE | FALSE |
| robust_up | BP | GO:1900744 | regulation of p38MAPK cascade | 4/1235 | 32/10880 | 0.499856403702672 | 0.999997914989212 | 0.999997914989212 | ULK4/GADD45A/PRMT1/HAND2 | 4 | FALSE | FALSE |
| robust_up | BP | GO:1903426 | regulation of reactive oxygen species biosynthetic proce | 4/1235 | 32/10880 | 0.499856403702672 | 0.999997914989212 | 0.999997914989212 | ZNF205/MPV17L/NDUFC2/SNCA | 4 | FALSE | FALSE |
| robust_up | BP | GO:1903749 | positive regulation of establishment of protein localizat | 4/1235 | 32/10880 | 0.499856403702672 | 0.999997914989212 | 0.999997914989212 | UBL5/BBC3/TOMM7/HPS4 | 4 | FALSE | FALSE |
| robust_up | BP | GO:0050790 | regulation of catalytic activity | 48/1235 | 420/10880 | 0.503467274928859 | 0.999997914989212 | 0.999997914989212 | CCDC125/UNC119/NPPA/THY1/ARRDC3/PABPN1/RFC4/ | 48 | TRUE | FALSE |
| robust_up | BP | GO:0043627 | response to estrogen | 5/1235 | 41/10880 | 0.504384690008246 | 0.999997914989212 | 0.999997914989212 | CCND1/MME/ESR1/PELP1/SRD5A1 | 5 | FALSE | FALSE |

| set | ONTOLOGY | ID | Description | GeneRatio | BgRatio | pvalue | p.adjust | qvalue | geneID | Count | contains_NPPA | contains_NPPB |
|---|---|---|---|---|---|---|---|---|---|---|---|---|
| robust_up | BP | GO:0048260 | positive regulation of receptor-mediated endocytosis | 5/1235 | 41/10880 | 0.504384690008246 | 0.999997914989212 | 0.999997914989212 | BICD1/APLN/SFRP4/B2M/CLU | 5 | FALSE | FALSE |
| robust_up | BP | GO:0099172 | presynapse organization | 5/1235 | 41/10880 | 0.504384690008246 | 0.999997914989212 | 0.999997914989212 | IL1RAP/FZD1/BSN/PCDH17/SNCA | 5 | FALSE | FALSE |
| robust_up | BP | GO:0120163 | negative regulation of cold-induced thermogenesis | 5/1235 | 41/10880 | 0.504384690008246 | 0.999997914989212 | 0.999997914989212 | ARRDC3/LAMA4/ZNF423/DOCK7/PCTP | 5 | FALSE | FALSE |
| robust_up | BP | GO:0170041 | non-proteinogenic amino acid metabolic process | 5/1235 | 41/10880 | 0.504384690008246 | 0.999997914989212 | 0.999997914989212 | DDO/ALDH4A1/ALDH18A1/ALDH5A1/AZIN2 | 5 | FALSE | FALSE |
| robust_up | BP | GO:1901524 | regulation of mitophagy | 5/1235 | 41/10880 | 0.504384690008246 | 0.999997914989212 | 0.999997914989212 | USP30/RBX1/OMA1/TOMM7/PARL | 5 | FALSE | FALSE |
| robust_up | BP | GO:1901570 | fatty acid derivative biosynthetic process | 5/1235 | 41/10880 | 0.504384690008246 | 0.999997914989212 | 0.999997914989212 | HSD17B12/EHHADH/ACSL6/SCP2/CBR4 | 5 | FALSE | FALSE |
| robust_up | BP | GO:1903409 | reactive oxygen species biosynthetic process | 5/1235 | 41/10880 | 0.504384690008246 | 0.999997914989212 | 0.999997914989212 | SOD1/ZNF205/MPV17L/NDUFC2/SNCA | 5 | FALSE | FALSE |
| robust_up | BP | GO:2000573 | positive regulation of DNA biosynthetic process | 5/1235 | 41/10880 | 0.504384690008246 | 0.999997914989212 | 0.999997914989212 | FBXO4/RFC4/SMOC2/HNRNPD/POLG2 | 5 | FALSE | FALSE |
| robust_up | BP | GO:0071826 | protein-RNA complex organization | 22/1235 | 191/10880 | 0.505097046521889 | 0.999997914989212 | 0.999997914989212 | SCAF11/RPS27L/SNRPB2/SF3B6/EIF2D/DENR/DDX39B | 22 | FALSE | FALSE |
| robust_up | BP | GO:0001933 | negative regulation of protein phosphorylation | 11/1235 | 94/10880 | 0.505446296154787 | 0.999997914989212 | 0.999997914989212 | NPPA/THY1/PKIA/PARP14/PTPRC/SRCIN1/GADD45A/CD | 11 | TRUE | FALSE |
| robust_up | BP | GO:0045137 | development of primary sexual characteristics | 17/1235 | 147/10880 | 0.506240919167356 | 0.999997914989212 | 0.999997914989212 | BAX/IRX5/CCND1/GAS2/AGO4/WDR48/ESR1/SOD1/AC | 17 | FALSE | FALSE |
| robust_up | BP | GO:0051236 | establishment of RNA localization | 17/1235 | 147/10880 | 0.506240919167356 | 0.999997914989212 | 0.999997914989212 | NUP43/PABPN1/NUP37/RANBP17/SNUPN/DDX39B/CHT | 17 | FALSE | FALSE |
| robust_up | BP | GO:1903825 | organic acid transmembrane transport | 12/1235 | 103/10880 | 0.50794362376981 | 0.999997914989212 | 0.999997914989212 | RGS2/GRM1/SLC16A9/GFAP/SLC6A13/SLC16A14/SLC25A | 12 | FALSE | FALSE |
| robust_up | BP | GO:0008652 | amino acid biosynthetic process | 6/1235 | 50/10880 | 0.507993514432831 | 0.999997914989212 | 0.999997914989212 | PYCR2/ALDH18A1/PSPH/MTAP/PYCR3/SERINC5 | 6 | FALSE | FALSE |
| robust_up | BP | GO:0030225 | macrophage differentiation | 6/1235 | 50/10880 | 0.507993514432831 | 0.999997914989212 | 0.999997914989212 | IL34/GAB3/MFSD8/INHBA/CASP8/NR3C1 | 6 | FALSE | FALSE |
| robust_up | BP | GO:0042987 | amyloid precursor protein catabolic process | 6/1235 | 50/10880 | 0.507993514432831 | 0.999997914989212 | 0.999997914989212 | SORL1/APOA1/CLU/GGA3/PIN1/BIN1 | 6 | FALSE | FALSE |
| robust_up | BP | GO:0072698 | protein localization to microtubule cytoskeleton | 6/1235 | 50/10880 | 0.507993514432831 | 0.999997914989212 | 0.999997914989212 | BICD1/KIAA0753/MAPRE3/MID1/CEP192/NSFL1C | 6 | FALSE | FALSE |
| robust_up | BP | GO:1904705 | regulation of vascular associated smooth muscle cell pro | 6/1235 | 50/10880 | 0.507993514432831 | 0.999997914989212 | 0.999997914989212 | MYOCD/APLN/PAK1/RBM10/EFEMP2/MEF2C | 6 | FALSE | FALSE |
| robust_up | BP | GO:0051347 | positive regulation of transferase activity | 13/1235 | 112/10880 | 0.510245749555811 | 0.999997914989212 | 0.999997914989212 | UNC119/ARRDC3/PABPN1/RFC4/PTPRC/SRCIN1/FGF1/P | 13 | FALSE | FALSE |
| robust_up | BP | GO:0097553 | calcium ion transmembrane import into cytosol | 13/1235 | 112/10880 | 0.510245749555811 | 0.999997914989212 | 0.999997914989212 | BAX/THY1/CXCL9/NOS1/TRPV3/PTPRC/GHITM/NOL3/PL | 13 | FALSE | FALSE |
| robust_up | BP | GO:0014910 | regulation of smooth muscle cell migration | 7/1235 | 59/10880 | 0.511031283472684 | 0.999997914989212 | 0.999997914989212 | MYOCD/SORL1/PAK1/MDK/MEF2C/DOCK7/ITGA2 | 7 | FALSE | FALSE |
| robust_up | BP | GO:0031113 | regulation of microtubule polymerization | 7/1235 | 59/10880 | 0.511031283472684 | 0.999997914989212 | 0.999997914989212 | SLAIN1/MAPRE3/PAK1/STMN1/EML2/PRUNE1/SNCA | 7 | FALSE | FALSE |
| robust_up | BP | GO:0046849 | bone remodeling | 7/1235 | 59/10880 | 0.511031283472684 | 0.999997914989212 | 0.999997914989212 | NCDN/EXT1/ADAM8/INPP5D/MDK/PTN/CTHRC1 | 7 | FALSE | FALSE |
| robust_up | BP | GO:0048644 | muscle organ morphogenesis | 7/1235 | 59/10880 | 0.511031283472684 | 0.999997914989212 | 0.999997914989212 | MYL2/TNNI3/TNNI1/FZD1/EFEMP2/FZD2/PTCD2 | 7 | FALSE | FALSE |
| robust_up | BP | GO:0061982 | meiosis I cell cycle process | 7/1235 | 59/10880 | 0.511031283472684 | 0.999997914989212 | 0.999997914989212 | MYBL1/CDC25A/AGO4/SIRT7/MAEL/MCMDC2/SLX4 | 7 | FALSE | FALSE |
| robust_up | BP | GO:0030198 | extracellular matrix organization | 26/1235 | 227/10880 | 0.512062341212619 | 0.999997914989212 | 0.999997914989212 | HSD17B12/EXT1/GFAP/APLP1/HPN/GAS2/ADAM8/VIPAS | 26 | FALSE | FALSE |
| robust_up | BP | GO:0043062 | extracellular structure organization | 26/1235 | 227/10880 | 0.512062341212619 | 0.999997914989212 | 0.999997914989212 | HSD17B12/EXT1/GFAP/APLP1/HPN/GAS2/ADAM8/VIPAS | 26 | FALSE | FALSE |
| robust_up | BP | GO:0045229 | external encapsulating structure organization | 26/1235 | 227/10880 | 0.512062341212619 | 0.999997914989212 | 0.999997914989212 | HSD17B12/EXT1/GFAP/APLP1/HPN/GAS2/ADAM8/VIPAS | 26 | FALSE | FALSE |
| robust_up | BP | GO:0051028 | mRNA transport | 14/1235 | 121/10880 | 0.512385818649392 | 0.999997914989212 | 0.999997914989212 | NUP43/PABPN1/NUP37/RANBP17/DDX39B/CHTOP/CET | 14 | FALSE | FALSE |
| robust_up | BP | GO:0071677 | positive regulation of mononuclear cell migration | 8/1235 | 68/10880 | 0.513679651262193 | 0.999997914989212 | 0.999997914989212 | JAM3/IL34/SPN/ADAM8/ITGA4/C1QBP/MDK/LGMN | 8 | FALSE | FALSE |
| robust_up | BP | GO:0009411 | response to UV | 15/1235 | 130/10880 | 0.514389184595528 | 0.999997914989212 | 0.999997914989212 | BAX/CCND1/BRSK1/FECH/MME/HMGN1/RHNO1/XPC/T[illegible] | 15 | FALSE | FALSE |
| robust_up | BP | GO:0032355 | response to estradiol | 9/1235 | 77/10880 | 0.516044912219252 | 0.999997914989212 | 0.999997914989212 | CCND1/HNRNPD/ESR1/PENK/MMP15/CASP8/CASP9/SR[illegible] | 9 | FALSE | FALSE |
| robust_up | BP | GO:0034763 | negative regulation of transmembrane transport | 9/1235 | 77/10880 | 0.516044912219252 | 0.999997914989212 | 0.999997914989212 | RGS2/CRBN/SUMO1/NOS1/OAZ2/RGS4/SLC43A2/SLC30 | 9 | FALSE | FALSE |
| robust_up | BP | GO:0072384 | organelle transport along microtubule | 9/1235 | 77/10880 | 0.516044912219252 | 0.999997914989212 | 0.999997914989212 | KIF13A/BICD1/AP3M2/BLOC1S5/BORCS7/UCHL1/KIF1A/ | 9 | FALSE | FALSE |
| robust_up | BP | GO:0002703 | regulation of leukocyte mediated immunity | 16/1235 | 139/10880 | 0.516275660541875 | 0.999997914989212 | 0.999997914989212 | SPN/PARP3/INPP5D/PTPRC/B2M/POMC/KMT5C/MSH2/ | 16 | FALSE | FALSE |
| robust_up | BP | GO:0045727 | positive regulation of translation | 16/1235 | 139/10880 | 0.516275660541875 | 0.999997914989212 | 0.999997914989212 | FBXO4/RPS27L/SMYD5/ZCCHC4/HNRNPD/UQCC2/COA3 | 16 | FALSE | FALSE |
| robust_up | BP | GO:0032635 | interleukin-6 production | 10/1235 | 86/10880 | 0.518194538735233 | 0.999997914989212 | 0.999997914989212 | NLRX1/INPP5D/IL1RAP/AKIRIN2/SETD4/IFIH1/ARHGEF2 | 10 | FALSE | FALSE |
| robust_up | BP | GO:0032675 | regulation of interleukin-6 production | 10/1235 | 86/10880 | 0.518194538735233 | 0.999997914989212 | 0.999997914989212 | NLRX1/INPP5D/IL1RAP/AKIRIN2/SETD4/IFIH1/ARHGEF2 | 10 | FALSE | FALSE |
| robust_up | BP | GO:0035725 | sodium ion transmembrane transport | 10/1235 | 86/10880 | 0.518194538735233 | 0.999997914989212 | 0.999997914989212 | SCN2B/NPPA/SLC6A13/NOS1/TRPV3/SLC9A5/CNNM4/T | 10 | TRUE | FALSE |
| robust_up | BP | GO:0048593 | camera-type eye morphogenesis | 10/1235 | 86/10880 | 0.518194538735233 | 0.999997914989212 | 0.999997914989212 | BAX/IRX5/BBS10/THY1/TTC8/PRDM1/HMGN1/KDM2B/ | 10 | FALSE | FALSE |
| robust_up | BP | GO:0008654 | phospholipid biosynthetic process | 25/1235 | 219/10880 | 0.520161423805188 | 0.999997914989212 | 0.999997914989212 | APOA1/DPM1/BPNT1/EFR3A/SLC44A3/DGKE/INPP5D/PI | 25 | FALSE | FALSE |
| robust_up | BP | GO:0033209 | tumor necrosis factor-mediated signaling pathway | 11/1235 | 95/10880 | 0.520174031760733 | 0.999997914989212 | 0.999997914989212 | EXT1/APOA1/TNFRSF4/EDA2R/CCDC3/NOL3/CASP1/CAS | 11 | FALSE | FALSE |
| robust_up | BP | GO:0010639 | negative regulation of organelle organization | 32/1235 | 281/10880 | 0.520837760128914 | 0.999997914989212 | 0.999997914989212 | TOM1L2/PARP3/LIMK2/MAD2L1/GHITM/IFI6/KIF24/ST | 32 | FALSE | FALSE |
| robust_up | BP | GO:0001780 | neutrophil homeostasis | 2/1235 | 15/10880 | 0.520859984679177 | 0.999997914989212 | 0.999997914989212 | TSPAN9/JAM3 | 2 | FALSE | FALSE |
| robust_up | BP | GO:0001964 | startle response | 2/1235 | 15/10880 | 0.520859984679177 | 0.999997914989212 | 0.999997914989212 | PENK/SLITRK6 | 2 | FALSE | FALSE |
| robust_up | BP | GO:0002223 | stimulatory C-type lectin receptor signaling pathway | 2/1235 | 15/10880 | 0.520859984679177 | 0.999997914989212 | 0.999997914989212 | PAK1/KLRD1 | 2 | FALSE | FALSE |
| robust_up | BP | GO:0003159 | morphogenesis of an endothelium | 2/1235 | 15/10880 | 0.520859984679177 | 0.999997914989212 | 0.999997914989212 | ITGAX/FGF1 | 2 | FALSE | FALSE |
| robust_up | BP | GO:0003417 | growth plate cartilage development | 2/1235 | 15/10880 | 0.520859984679177 | 0.999997914989212 | 0.999997914989212 | IFT80/COL27A1 | 2 | FALSE | FALSE |
| robust_up | BP | GO:0006086 | pyruvate decarboxylation to acetyl-CoA | 2/1235 | 15/10880 | 0.520859984679177 | 0.999997914989212 | 0.999997914989212 | DLD/SIRT4 | 2 | FALSE | FALSE |
| robust_up | BP | GO:0006999 | nuclear pore organization | 2/1235 | 15/10880 | 0.520859984679177 | 0.999997914989212 | 0.999997914989212 | TMEM170A/NUP54 | 2 | FALSE | FALSE |
| robust_up | BP | GO:0016114 | terpenoid biosynthetic process | 2/1235 | 15/10880 | 0.520859984679177 | 0.999997914989212 | 0.999997914989212 | DPM1/DPM3 | 2 | FALSE | FALSE |
| robust_up | BP | GO:0019228 | neuronal action potential | 2/1235 | 15/10880 | 0.520859984679177 | 0.999997914989212 | 0.999997914989212 | BBS10/SOD1 | 2 | FALSE | FALSE |
| robust_up | BP | GO:0021542 | dentate gyrus development | 2/1235 | 15/10880 | 0.520859984679177 | 0.999997914989212 | 0.999997914989212 | ATAT1/MDK | 2 | FALSE | FALSE |
| robust_up | BP | GO:0022010 | central nervous system myelination | 2/1235 | 15/10880 | 0.520859984679177 | 0.999997914989212 | 0.999997914989212 | TENM4/CLU | 2 | FALSE | FALSE |
| robust_up | BP | GO:0032252 | secretory granule localization | 2/1235 | 15/10880 | 0.520859984679177 | 0.999997914989212 | 0.999997914989212 | CADPS/KIF1A | 2 | FALSE | FALSE |
| robust_up | BP | GO:0032291 | axon ensheathment in central nervous system | 2/1235 | 15/10880 | 0.520859984679177 | 0.999997914989212 | 0.999997914989212 | TENM4/CLU | 2 | FALSE | FALSE |
| robust_up | BP | GO:0032691 | negative regulation of interleukin-1 beta production | 2/1235 | 15/10880 | 0.520859984679177 | 0.999997914989212 | 0.999997914989212 | APOA1/CARD8 | 2 | FALSE | FALSE |
| robust_up | BP | GO:0032874 | positive regulation of stress-activated MAPK cascade | 2/1235 | 15/10880 | 0.520859984679177 | 0.999997914989212 | 0.999997914989212 | MID1/NOD1 | 2 | FALSE | FALSE |
| robust_up | BP | GO:0035269 | protein O-linked glycosylation via mannose | 2/1235 | 15/10880 | 0.520859984679177 | 0.999997914989212 | 0.999997914989212 | DPM1/DPM3 | 2 | FALSE | FALSE |
| robust_up | BP | GO:0042219 | modified amino acid catabolic process | 2/1235 | 15/10880 | 0.520859984679177 | 0.999997914989212 | 0.999997914989212 | ALDH4A1/DIO2 | 2 | FALSE | FALSE |
| robust_up | BP | GO:0043129 | surfactant homeostasis | 2/1235 | 15/10880 | 0.520859984679177 | 0.999997914989212 | 0.999997914989212 | OAS1/ITGB6 | 2 | FALSE | FALSE |
| robust_up | BP | GO:0043501 | skeletal muscle adaptation | 2/1235 | 15/10880 | 0.520859984679177 | 0.999997914989212 | 0.999997914989212 | CAMK2B/TNNI1 | 2 | FALSE | FALSE |

| set | ONTOLOGY | ID | Description | GeneRatio | BgRatio | pvalue | p.adjust | qvalue | geneID | Count | contains_NPPA | contains_NPPB |
|---|---|---|---|---|---|---|---|---|---|---|---|---|
| robust_up | BP | GO:0043506 | regulation of JUN kinase activity | 2/1235 | 15/10880 | 0.520859984679177 | 0.999997914989212 | 0.999997914989212 | NPPA/TRAF2 | 2 | TRUE | FALSE |
| robust_up | BP | GO:0044321 | response to leptin | 2/1235 | 15/10880 | 0.520859984679177 | 0.999997914989212 | 0.999997914989212 | CCND1/BBS2 | 2 | FALSE | FALSE |
| robust_up | BP | GO:0044819 | mitotic G1/S transition checkpoint signaling | 2/1235 | 15/10880 | 0.520859984679177 | 0.999997914989212 | 0.999997914989212 | CCND1/RPS27L | 2 | FALSE | FALSE |
| robust_up | BP | GO:0046341 | CDP-diacylglycerol metabolic process | 2/1235 | 15/10880 | 0.520859984679177 | 0.999997914989212 | 0.999997914989212 | CDIPT/GPAM | 2 | FALSE | FALSE |
| robust_up | BP | GO:0046597 | host-mediated suppression of symbiont invasion | 2/1235 | 15/10880 | 0.520859984679177 | 0.999997914989212 | 0.999997914989212 | LY6E/CD74 | 2 | FALSE | FALSE |
| robust_up | BP | GO:0048311 | mitochondrion distribution | 2/1235 | 15/10880 | 0.520859984679177 | 0.999997914989212 | 0.999997914989212 | TSPAN9/TRAK1 | 2 | FALSE | FALSE |
| robust_up | BP | GO:0051315 | attachment of mitotic spindle microtubules to kinetocho | 2/1235 | 15/10880 | 0.520859984679177 | 0.999997914989212 | 0.999997914989212 | SKA2/BOD1 | 2 | FALSE | FALSE |
| robust_up | BP | GO:0061154 | endothelial tube morphogenesis | 2/1235 | 15/10880 | 0.520859984679177 | 0.999997914989212 | 0.999997914989212 | ITGAX/FGF1 | 2 | FALSE | FALSE |
| robust_up | BP | GO:0061158 | 3'-UTR-mediated mRNA destabilization | 2/1235 | 15/10880 | 0.520859984679177 | 0.999997914989212 | 0.999997914989212 | HNRNPD/CPEB3 | 2 | FALSE | FALSE |
| robust_up | BP | GO:0070304 | positive regulation of stress-activated protein kinase sig | 2/1235 | 15/10880 | 0.520859984679177 | 0.999997914989212 | 0.999997914989212 | MID1/NOD1 | 2 | FALSE | FALSE |
| robust_up | BP | GO:0071318 | cellular response to ATP | 2/1235 | 15/10880 | 0.520859984679177 | 0.999997914989212 | 0.999997914989212 | CIB2/SOD1 | 2 | FALSE | FALSE |
| robust_up | BP | GO:0071397 | cellular response to cholesterol | 2/1235 | 15/10880 | 0.520859984679177 | 0.999997914989212 | 0.999997914989212 | OSBPL7/INHBA | 2 | FALSE | FALSE |
| robust_up | BP | GO:1903265 | positive regulation of tumor necrosis factor-mediated s | 2/1235 | 15/10880 | 0.520859984679177 | 0.999997914989212 | 0.999997914989212 | CASP1/TRAF2 | 2 | FALSE | FALSE |
| robust_up | BP | GO:1903830 | magnesium ion transmembrane transport | 2/1235 | 15/10880 | 0.520859984679177 | 0.999997914989212 | 0.999997914989212 | TUSC3/CNNM4 | 2 | FALSE | FALSE |
| robust_up | BP | GO:1904754 | positive regulation of vascular associated smooth muscle | 2/1235 | 15/10880 | 0.520859984679177 | 0.999997914989212 | 0.999997914989212 | PAK1/DOCK7 | 2 | FALSE | FALSE |
| robust_up | BP | GO:1990840 | response to lectin | 2/1235 | 15/10880 | 0.520859984679177 | 0.999997914989212 | 0.999997914989212 | PAK1/KLRD1 | 2 | FALSE | FALSE |
| robust_up | BP | GO:1990858 | cellular response to lectin | 2/1235 | 15/10880 | 0.520859984679177 | 0.999997914989212 | 0.999997914989212 | PAK1/KLRD1 | 2 | FALSE | FALSE |
| robust_up | BP | GO:0002026 | regulation of the force of heart contraction | 3/1235 | 24/10880 | 0.523115300578371 | 0.999997914989212 | 0.999997914989212 | MYL2/NOS1/APLN | 3 | FALSE | FALSE |
| robust_up | BP | GO:0007064 | mitotic sister chromatid cohesion | 3/1235 | 24/10880 | 0.523115300578371 | 0.999997914989212 | 0.999997914989212 | POGZ/NAA10/BOD1 | 3 | FALSE | FALSE |
| robust_up | BP | GO:0015012 | heparan sulfate proteoglycan biosynthetic process | 3/1235 | 24/10880 | 0.523115300578371 | 0.999997914989212 | 0.999997914989212 | EXT1/EXTL1/XYLT2 | 3 | FALSE | FALSE |
| robust_up | BP | GO:0019098 | reproductive behavior | 3/1235 | 24/10880 | 0.523115300578371 | 0.999997914989212 | 0.999997914989212 | DDO/ACVR2A/NR3C1 | 3 | FALSE | FALSE |
| robust_up | BP | GO:0031468 | nuclear membrane reassembly | 3/1235 | 24/10880 | 0.523115300578371 | 0.999997914989212 | 0.999997914989212 | REEP4/NSFL1C/UBE2I | 3 | FALSE | FALSE |
| robust_up | BP | GO:0045880 | positive regulation of smoothened signaling pathway | 3/1235 | 24/10880 | 0.523115300578371 | 0.999997914989212 | 0.999997914989212 | TTC23/GORAB/STK36 | 3 | FALSE | FALSE |
| robust_up | BP | GO:0050892 | intestinal absorption | 3/1235 | 24/10880 | 0.523115300578371 | 0.999997914989212 | 0.999997914989212 | APOA1/EPB41/SLC26A6 | 3 | FALSE | FALSE |
| robust_up | BP | GO:0086064 | cell communication by electrical coupling involved in ca | 3/1235 | 24/10880 | 0.523115300578371 | 0.999997914989212 | 0.999997914989212 | IRX3/TBX5/ATP1A3 | 3 | FALSE | FALSE |
| robust_up | BP | GO:0120161 | regulation of cold-induced thermogenesis | 13/1235 | 113/10880 | 0.5237426517318 | 0.999997914989212 | 0.999997914989212 | SFXN5/ARRDC3/GATM/DIO2/LAMA4/CNOT3/HDAC3/PR | 13 | FALSE | FALSE |
| robust_up | BP | GO:1903322 | positive regulation of protein modification by small pro | 13/1235 | 113/10880 | 0.5237426517318 | 0.999997914989212 | 0.999997914989212 | ARRDC3/FBXO4/RCHY1/PDCD6/HDAC3/PSMD10/CDK5R | 13 | FALSE | FALSE |
| robust_up | BP | GO:0006403 | RNA localization | 21/1235 | 184/10880 | 0.524414832271875 | 0.999997914989212 | 0.999997914989212 | NUP43/BICD1/PABPN1/NUP37/RANBP17/SNUPN/DDX3[illegible] | 21 | FALSE | FALSE |
| robust_up | BP | GO:0006692 | prostanoid metabolic process | 4/1235 | 33/10880 | 0.524908637418642 | 0.999997914989212 | 0.999997914989212 | MGST3/PTGDS/CTHRC1/CD74 | 4 | FALSE | FALSE |
| robust_up | BP | GO:0043393 | regulation of protein binding | 4/1235 | 33/10880 | 0.524908637418642 | 0.999997914989212 | 0.999997914989212 | BAX/ITGA4/DNAJB2/TMC8 | 4 | FALSE | FALSE |
| robust_up | BP | GO:0046622 | positive regulation of organ growth | 4/1235 | 33/10880 | 0.524908637418642 | 0.999997914989212 | 0.999997914989212 | CACNA2D2/MEF2C/TBX5/CCNB1 | 4 | FALSE | FALSE |
| robust_up | BP | GO:0070266 | necroptotic process | 4/1235 | 33/10880 | 0.524908637418642 | 0.999997914989212 | 0.999997914989212 | CASP8/ARHGEF2/CASP6/MUTYH | 4 | FALSE | FALSE |
| robust_up | BP | GO:1901797 | negative regulation of signal transduction by p53 class | 4/1235 | 33/10880 | 0.524908637418642 | 0.999997914989212 | 0.999997914989212 | ARMC10/PSMD10/RBX1/CD74 | 4 | FALSE | FALSE |
| robust_up | BP | GO:1904385 | cellular response to angiotensin | 4/1235 | 33/10880 | 0.524908637418642 | 0.999997914989212 | 0.999997914989212 | NPPA/CAMK2A/INHBA/SLC26A6 | 4 | TRUE | FALSE |
| robust_up | BP | GO:1905508 | protein localization to microtubule organizing center | 4/1235 | 33/10880 | 0.524908637418642 | 0.999997914989212 | 0.999997914989212 | BICD1/KIAA0753/CEP192/NSFL1C | 4 | FALSE | FALSE |
| robust_up | BP | GO:0043409 | negative regulation of MAPK cascade | 14/1235 | 122/10880 | 0.525373179420407 | 0.999997914989212 | 0.999997914989212 | RGS2/NPPA/GBP1/DACT1/PTPRC/UCHL1/HDAC3/PSMD1 | 14 | TRUE | FALSE |
| robust_up | BP | GO:0051259 | protein complex oligomerization | 22/1235 | 193/10880 | 0.525846958460605 | 0.999997914989212 | 0.999997914989212 | HPRT1/ISG15/SNUPN/OAS1/EVL/KCTD6/KCNA4/KCTD17 | 22 | FALSE | FALSE |
| robust_up | BP | GO:0002823 | negative regulation of adaptive immune response based | 5/1235 | 42/10880 | 0.526538547396886 | 0.999997914989212 | 0.999997914989212 | SPN/PARP3/PTPRC/KLRD1/LGALS1 | 5 | FALSE | FALSE |
| robust_up | BP | GO:0009225 | nucleotide-sugar metabolic process | 5/1235 | 42/10880 | 0.526538547396886 | 0.999997914989212 | 0.999997914989212 | DPM1/MPI/GUK1/GNPDA1/TGDS | 5 | FALSE | FALSE |
| robust_up | BP | GO:0060976 | coronary vasculature development | 5/1235 | 42/10880 | 0.526538547396886 | 0.999997914989212 | 0.999997914989212 | MYOCD/PRDM1/APLN/HAND2/TBX5 | 5 | FALSE | FALSE |
| robust_up | BP | GO:0071526 | semaphorin-plexin signaling pathway | 5/1235 | 42/10880 | 0.526538547396886 | 0.999997914989212 | 0.999997914989212 | SEMA5A/SEMA5B/PLXNC1/HAND2/SEMA6C | 5 | FALSE | FALSE |
| robust_up | BP | GO:1900181 | negative regulation of protein localization to nucleus | 5/1235 | 42/10880 | 0.526538547396886 | 0.999997914989212 | 0.999997914989212 | MDFIC/MAGED1/FBXO4/PKIA/SUMO1 | 5 | FALSE | FALSE |
| robust_up | BP | GO:2000242 | negative regulation of reproductive process | 5/1235 | 42/10880 | 0.526538547396886 | 0.999997914989212 | 0.999997914989212 | SOD1/PTGDS/SHB/MAEL/KIT | 5 | FALSE | FALSE |
| robust_up | BP | GO:0001659 | temperature homeostasis | 15/1235 | 131/10880 | 0.526920938363691 | 0.999997914989212 | 0.999997914989212 | SFXN5/ARRDC3/GATM/DIO2/APLN/LAMA4/NAPEPLD/CN | 15 | FALSE | FALSE |
| robust_up | BP | GO:0030101 | natural killer cell activation | 6/1235 | 51/10880 | 0.528068444468874 | 0.999997914989212 | 0.999997914989212 | RABL3/PRDM1/RHBDD3/PTPRC/CASP8/KLRD1 | 6 | FALSE | FALSE |
| robust_up | BP | GO:0038034 | signal transduction in absence of ligand | 6/1235 | 51/10880 | 0.528068444468874 | 0.999997914989212 | 0.999997914989212 | BAX/UNC5B/IFI6/INHBA/BAK1/MOAP1 | 6 | FALSE | FALSE |
| robust_up | BP | GO:0097192 | extrinsic apoptotic signaling pathway in absence of ligan | 6/1235 | 51/10880 | 0.528068444468874 | 0.999997914989212 | 0.999997914989212 | BAX/UNC5B/IFI6/INHBA/BAK1/MOAP1 | 6 | FALSE | FALSE |
| robust_up | BP | GO:2000134 | negative regulation of G1/S transition of mitotic cell cycl | 6/1235 | 51/10880 | 0.528068444468874 | 0.999997914989212 | 0.999997914989212 | CCND1/RPS27L/PRMT2/DACT1/INHBA/BRD7 | 6 | FALSE | FALSE |
| robust_up | BP | GO:0003205 | cardiac chamber development | 16/1235 | 140/10880 | 0.528396860960939 | 0.999997914989212 | 0.999997914989212 | MYOCD/MYL2/TNNI3/TNNI1/PRDM1/FZD1/MKS1/FZD2 | 16 | FALSE | FALSE |
| robust_up | BP | GO:0010563 | negative regulation of phosphorus metabolic process | 16/1235 | 140/10880 | 0.528396860960939 | 0.999997914989212 | 0.999997914989212 | NPPA/THY1/DYNLL1/PKIA/PARP14/PTPRC/SRCIN1/GADD | 16 | TRUE | FALSE |
| robust_up | BP | GO:0045936 | negative regulation of phosphate metabolic process | 16/1235 | 140/10880 | 0.528396860960939 | 0.999997914989212 | 0.999997914989212 | NPPA/THY1/DYNLL1/PKIA/PARP14/PTPRC/SRCIN1/GADD | 16 | TRUE | FALSE |
| robust_up | BP | GO:0031122 | cytoplasmic microtubule organization | 7/1235 | 60/10880 | 0.529521534478455 | 0.999997914989212 | 0.999997914989212 | KATNAL2/LIMK2/SLAIN1/CCDC88B/TUBG2/CIB1/TBCB | 7 | FALSE | FALSE |
| robust_up | BP | GO:0033627 | cell adhesion mediated by integrin | 7/1235 | 60/10880 | 0.529521534478455 | 0.999997914989212 | 0.999997914989212 | JAM3/EXT1/COL16A1/ITGA4/CIB1/ITGB6/ITGA2 | 7 | FALSE | FALSE |
| robust_up | BP | GO:0072527 | pyrimidine-containing compound metabolic process | 7/1235 | 60/10880 | 0.529521534478455 | 0.999997914989212 | 0.999997914989212 | UNG/CMPK2/TYMP/NT5M/DHODH/DCTPP1/NME5 | 7 | FALSE | FALSE |
| robust_up | BP | GO:1990266 | neutrophil migration | 7/1235 | 60/10880 | 0.529521534478455 | 0.999997914989212 | 0.999997914989212 | JAM3/JAML/CXCL9/ADAM8/C1QBP/MDK/CD74 | 7 | FALSE | FALSE |
| robust_up | BP | GO:0072330 | monocarboxylic acid biosynthetic process | 17/1235 | 149/10880 | 0.529809757132746 | 0.999997914989212 | 0.999997914989212 | HSD17B12/EHHADH/GATM/OSBPL7/TECRL/HSD17B8/PT | 17 | FALSE | FALSE |
| robust_up | BP | GO:0033559 | unsaturated fatty acid metabolic process | 8/1235 | 69/10880 | 0.530910326713776 | 0.999997914989212 | 0.999997914989212 | EHHADH/ACAA1/MGST3/PTGDS/DECR2/SCP2/CTHRC1/[illegible] | 8 | FALSE | FALSE |
| robust_up | BP | GO:0043648 | dicarboxylic acid metabolic process | 8/1235 | 69/10880 | 0.530910326713776 | 0.999997914989212 | 0.999997914989212 | DDO/ALDH4A1/ALDH18A1/DLD/QPRT/ADHFE1/ALDH5A | 8 | FALSE | FALSE |
| robust_up | BP | GO:0019218 | regulation of steroid metabolic process | 9/1235 | 78/10880 | 0.532243298604409 | 0.999997914989212 | 0.999997914989212 | APOA1/CLCN2/FGF1/NR3C1/LMF1/ARV1/SCP2/KIT/EPH | 9 | FALSE | FALSE |
| robust_up | BP | GO:0006643 | membrane lipid metabolic process | 19/1235 | 167/10880 | 0.532474082577115 | 0.999997914989212 | 0.999997914989212 | BAX/DPM1/B4GALNT1/GAL3ST3/PGAP3/TECRL/MFSD8/ | 19 | FALSE | FALSE |
| robust_up | BP | GO:0006820 | monoatomic anion transport | 10/1235 | 87/10880 | 0.533526901310787 | 0.999997914989212 | 0.999997914989212 | SLC25A27/VDAC3/CLCN2/GABRE/MFSD8/SLC12A9/FXYD | 10 | FALSE | FALSE |
| robust_up | BP | GO:0048259 | regulation of receptor-mediated endocytosis | 10/1235 | 87/10880 | 0.533526901310787 | 0.999997914989212 | 0.999997914989212 | NCDN/UNC119/BICD1/APLN/SFRP4/B2M/CLU/ANKRD13 | 10 | FALSE | FALSE |

| set | ONTOLOGY | ID | Description | GeneRatio | BgRatio | pvalue | p.adjust | qvalue | geneID | Count | contains_NPPA | contains_NPPB |
|---|---|---|---|---|---|---|---|---|---|---|---|---|
| robust_up | BP | GO:0006633 | fatty acid biosynthetic process | 13/1235 | 114/10880 | 0.537129316553344 | 0.999997914989212 | 0.999997914989212 | HSD17B12/EHHADH/TECRL/HSD17B8/PTGDS/PRKAB2/D | 13 | FALSE | FALSE |
| robust_up | BP | GO:0043270 | positive regulation of monoatomic ion transport | 13/1235 | 114/10880 | 0.537129316553344 | 0.999997914989212 | 0.999997914989212 | SCN2B/BAX/NPPA/THY1/CXCL9/NOS1/TRPV3/CAMK2A/ | 13 | TRUE | FALSE |
| robust_up | BP | GO:1901875 | positive regulation of post-translational protein modifica | 13/1235 | 114/10880 | 0.537129316553344 | 0.999997914989212 | 0.999997914989212 | ARRDC3/FBXO4/RCHY1/PDCD6/HDAC3/PSMD10/CDK5R | 13 | FALSE | FALSE |
| robust_up | BP | GO:0007626 | locomotory behavior | 15/1235 | 132/10880 | 0.539359682971255 | 0.999997914989212 | 0.999997914989212 | GRM1/HPRT1/ARRDC3/CRBN/RNF170/ATXN1/BORCS7/U | 15 | FALSE | FALSE |
| robust_up | BP | GO:0071824 | protein-DNA complex organization | 18/1235 | 159/10880 | 0.542500113720164 | 0.999997914989212 | 0.999997914989212 | MED11/RAD52/HMBOX1/NAP1L3/ESR1/POGZ/BRF2/M | 18 | FALSE | FALSE |
| robust_up | BP | GO:0034248 | regulation of amide metabolic process | 7/1235 | 61/10880 | 0.547734564633245 | 0.999997914989212 | 0.999997914989212 | SORL1/CLU/SIRT4/GGA3/PIN1/SNCA/BIN1 | 7 | FALSE | FALSE |
| robust_up | BP | GO:0048706 | embryonic skeletal system development | 7/1235 | 61/10880 | 0.547734564633245 | 0.999997914989212 | 0.999997914989212 | EXT1/IRX5/MKS1/ACVR2A/HAND2/FLVCR1/MBTD1 | 7 | FALSE | FALSE |
| robust_up | BP | GO:1990874 | vascular associated smooth muscle cell proliferation | 6/1235 | 52/10880 | 0.547799452080574 | 0.999997914989212 | 0.999997914989212 | MYOCD/APLN/PAK1/RBM10/EFEMP2/MEF2C | 6 | FALSE | FALSE |
| robust_up | BP | GO:0014033 | neural crest cell differentiation | 8/1235 | 70/10880 | 0.54791000260158 | 0.999997914989212 | 0.999997914989212 | SEMA5A/EXT1/KLHL12/SEMA5B/PDCD6/HAND2/MEF2C | 8 | FALSE | FALSE |
| robust_up | BP | GO:0071230 | cellular response to amino acid stimulus | 8/1235 | 70/10880 | 0.54791000260158 | 0.999997914989212 | 0.999997914989212 | COL16A1/HNRNPD/SESN2/COL4A6/PRMT1/RBX1/CPEB | 8 | FALSE | FALSE |
| robust_up | BP | GO:0120162 | positive regulation of cold-induced thermogenesis | 8/1235 | 70/10880 | 0.54791000260158 | 0.999997914989212 | 0.999997914989212 | SFXN5/GATM/DIO2/CNOT3/HDAC3/PRKAB2/OMA1/G0S | 8 | FALSE | FALSE |
| robust_up | BP | GO:0001776 | leukocyte homeostasis | 9/1235 | 79/10880 | 0.548244341196909 | 0.999997914989212 | 0.999997914989212 | TSPAN9/JAM3/BAX/WDR37/BAK1/MEF2C/GPAM/DOCK | 9 | FALSE | FALSE |
| robust_up | BP | GO:0071346 | cellular response to type II interferon | 9/1235 | 79/10880 | 0.548244341196909 | 0.999997914989212 | 0.999997914989212 | GBP1/NLRC5/PARP14/GAPDH/PARP9/CAMK2A/CASP1/I | 9 | FALSE | FALSE |
| robust_up | BP | GO:0002820 | negative regulation of adaptive immune response | 5/1235 | 43/10880 | 0.548245501960221 | 0.999997914989212 | 0.999997914989212 | SPN/PARP3/PTPRC/KLRD1/LGALS1 | 5 | FALSE | FALSE |
| robust_up | BP | GO:0010332 | response to gamma radiation | 5/1235 | 43/10880 | 0.548245501960221 | 0.999997914989212 | 0.999997914989212 | BAX/PTPRC/MEN1/BAK1/GTF2H5 | 5 | FALSE | FALSE |
| robust_up | BP | GO:0042733 | embryonic digit morphogenesis | 5/1235 | 43/10880 | 0.548245501960221 | 0.999997914989212 | 0.999997914989212 | BAX/TMEM231/MKS1/HAND2/FLVCR1 | 5 | FALSE | FALSE |
| robust_up | BP | GO:0086009 | membrane repolarization | 5/1235 | 43/10880 | 0.548245501960221 | 0.999997914989212 | 0.999997914989212 | SCN2B/NPPA/NOS1/KCNJ3/CACNB3 | 5 | TRUE | FALSE |
| robust_up | BP | GO:1903747 | regulation of establishment of protein localization to m | 5/1235 | 43/10880 | 0.548245501960221 | 0.999997914989212 | 0.999997914989212 | UBL5/BBC3/TOMM7/HPS4/PARL | 5 | FALSE | FALSE |
| robust_up | BP | GO:0016579 | protein deubiquitination | 10/1235 | 88/10880 | 0.548687373228355 | 0.999997914989212 | 0.999997914989212 | USP30/UCHL1/USP20/USP11/USP4/DNAJB2/SENP8/USP | 10 | FALSE | FALSE |
| robust_up | BP | GO:0007269 | neurotransmitter secretion | 11/1235 | 97/10880 | 0.549206581385561 | 0.999997914989212 | 0.999997914989212 | CADPS/BRSK1/SNPH/LIN7B/EFR3A/SLC30A1/CAMK2A/M | 11 | FALSE | FALSE |
| robust_up | BP | GO:0099643 | signal release from synapse | 11/1235 | 97/10880 | 0.549206581385561 | 0.999997914989212 | 0.999997914989212 | CADPS/BRSK1/SNPH/LIN7B/EFR3A/SLC30A1/CAMK2A/M | 11 | FALSE | FALSE |
| robust_up | BP | GO:0006901 | vesicle coating | 4/1235 | 34/10880 | 0.549338664832123 | 0.999997914989212 | 0.999997914989212 | TRAPPC2/KLHL12/AP3M2/PDCD6 | 4 | FALSE | FALSE |
| robust_up | BP | GO:0014911 | positive regulation of smooth muscle cell migration | 4/1235 | 34/10880 | 0.549338664832123 | 0.999997914989212 | 0.999997914989212 | PAK1/MDK/DOCK7/ITGA2 | 4 | FALSE | FALSE |
| robust_up | BP | GO:0022616 | DNA strand elongation | 4/1235 | 34/10880 | 0.549338664832123 | 0.999997914989212 | 0.999997914989212 | RFC4/RUVBL1/TFPT/INO80C | 4 | FALSE | FALSE |
| robust_up | BP | GO:0042168 | heme metabolic process | 4/1235 | 34/10880 | 0.549338664832123 | 0.999997914989212 | 0.999997914989212 | FECH/TMEM14C/FLVCR1/SLCO2B1 | 4 | FALSE | FALSE |
| robust_up | BP | GO:0051294 | establishment of spindle orientation | 4/1235 | 34/10880 | 0.549338664832123 | 0.999997914989212 | 0.999997914989212 | SKA2/MAD2L1/HDAC3/NSFL1C | 4 | FALSE | FALSE |
| robust_up | BP | GO:0060999 | positive regulation of dendritic spine development | 4/1235 | 34/10880 | 0.549338664832123 | 0.999997914989212 | 0.999997914989212 | CAMK2B/MAPRE3/SLC30A1/CPEB3 | 4 | FALSE | FALSE |
| robust_up | BP | GO:0061900 | glial cell activation | 4/1235 | 34/10880 | 0.549338664832123 | 0.999997914989212 | 0.999997914989212 | PTPRC/CLU/IFNGR2/SNCA | 4 | FALSE | FALSE |
| robust_up | BP | GO:0086005 | ventricular cardiac muscle cell action potential | 4/1235 | 34/10880 | 0.549338664832123 | 0.999997914989212 | 0.999997914989212 | SCN2B/NOS1/KCNJ3/BIN1 | 4 | FALSE | FALSE |
| robust_up | BP | GO:1903046 | meiotic cell cycle process | 12/1235 | 106/10880 | 0.549780077086739 | 0.999997914989212 | 0.999997914989212 | SKA2/KATNAL2/MYBL1/CDC25A/AGO4/SIRT7/RAB24/T | 12 | FALSE | FALSE |
| robust_up | BP | GO:0048736 | appendage development | 14/1235 | 124/10880 | 0.55103351959588 | 0.999997914989212 | 0.999997914989212 | BAX/EXT1/CRBN/B4GALNT1/TMEM231/MKS1/HAND2/B | 14 | FALSE | FALSE |
| robust_up | BP | GO:0060173 | limb development | 14/1235 | 124/10880 | 0.55103351959588 | 0.999997914989212 | 0.999997914989212 | BAX/EXT1/CRBN/B4GALNT1/TMEM231/MKS1/HAND2/B | 14 | FALSE | FALSE |
| robust_up | BP | GO:0002715 | regulation of natural killer cell mediated immunity | 3/1235 | 25/10880 | 0.551648852326396 | 0.999997914989212 | 0.999997914989212 | INPP5D/HLA-B/KLRD1 | 3 | FALSE | FALSE |
| robust_up | BP | GO:0006783 | heme biosynthetic process | 3/1235 | 25/10880 | 0.551648852326396 | 0.999997914989212 | 0.999997914989212 | FECH/TMEM14C/FLVCR1 | 3 | FALSE | FALSE |
| robust_up | BP | GO:0032232 | negative regulation of actin filament bundle assembly | 3/1235 | 25/10880 | 0.551648852326396 | 0.999997914989212 | 0.999997914989212 | STMN1/PHLDB2/CGNL1 | 3 | FALSE | FALSE |
| robust_up | BP | GO:0032814 | regulation of natural killer cell activation | 3/1235 | 25/10880 | 0.551648852326396 | 0.999997914989212 | 0.999997914989212 | PRDM1/RHBDD3/KLRD1 | 3 | FALSE | FALSE |
| robust_up | BP | GO:0033119 | negative regulation of RNA splicing | 3/1235 | 25/10880 | 0.551648852326396 | 0.999997914989212 | 0.999997914989212 | C1QBP/RBM10/RPS26 | 3 | FALSE | FALSE |
| robust_up | BP | GO:0033687 | osteoblast proliferation | 3/1235 | 25/10880 | 0.551648852326396 | 0.999997914989212 | 0.999997914989212 | ATRAID/IFT80/CTHRC1 | 3 | FALSE | FALSE |
| robust_up | BP | GO:0042026 | protein refolding | 3/1235 | 25/10880 | 0.551648852326396 | 0.999997914989212 | 0.999997914989212 | HSPB1/B2M/DNAJB2 | 3 | FALSE | FALSE |
| robust_up | BP | GO:0042092 | type 2 immune response | 3/1235 | 25/10880 | 0.551648852326396 | 0.999997914989212 | 0.999997914989212 | MEN1/RSAD2/CD74 | 3 | FALSE | FALSE |
| robust_up | BP | GO:0042269 | regulation of natural killer cell mediated cytotoxicity | 3/1235 | 25/10880 | 0.551648852326396 | 0.999997914989212 | 0.999997914989212 | INPP5D/HLA-B/KLRD1 | 3 | FALSE | FALSE |
| robust_up | BP | GO:0051385 | response to mineralocorticoid | 3/1235 | 25/10880 | 0.551648852326396 | 0.999997914989212 | 0.999997914989212 | CCND1/PTPRC/INHBA | 3 | FALSE | FALSE |
| robust_up | BP | GO:1904357 | negative regulation of telomere maintenance via telome | 3/1235 | 25/10880 | 0.551648852326396 | 0.999997914989212 | 0.999997914989212 | PARP3/SLX4/DCP2 | 3 | FALSE | FALSE |
| robust_up | BP | GO:0009410 | response to xenobiotic stimulus | 29/1235 | 258/10880 | 0.552529193470319 | 0.999997914989212 | 0.999997914989212 | CCND1/FECH/CYB5B/NOS1/RHBDD3/RECQL5/FMO4/FZD | 29 | FALSE | FALSE |
| robust_up | BP | GO:0051924 | regulation of calcium ion transport | 17/1235 | 151/10880 | 0.553056694574428 | 0.999997914989212 | 0.999997914989212 | BAX/CAMK2B/NPPA/THY1/CXCL9/EPB41/SUMO1/HOME | 17 | TRUE | FALSE |
| robust_up | BP | GO:0045926 | negative regulation of growth | 18/1235 | 160/10880 | 0.55374967007914 | 0.999997914989212 | 0.999997914989212 | SEMA5A/RGS2/NPPA/MYL2/CCDC85B/BBS2/DACT3/RGS | 18 | TRUE | FALSE |
| robust_up | BP | GO:0031349 | positive regulation of defense response | 42/1235 | 374/10880 | 0.555093435557262 | 0.999997914989212 | 0.999997914989212 | NLRX1/PCBP2/GBP1/ADAM8/LYPLAL1/ATAT1/RNF170/N | 42 | FALSE | FALSE |
| robust_up | BP | GO:0051648 | vesicle localization | 21/1235 | 187/10880 | 0.555847375778299 | 0.999997914989212 | 0.999997914989212 | KIF13A/CADPS/BRSK1/TRAPPC2/KLHL12/BBS2/LIN7B/A | 21 | FALSE | FALSE |
| robust_up | BP | GO:0002483 | antigen processing and presentation of endogenous pep | 2/1235 | 16/10880 | 0.556664280079825 | 0.999997914989212 | 0.999997914989212 | B2M/HLA-B | 2 | FALSE | FALSE |
| robust_up | BP | GO:0002902 | regulation of B cell apoptotic process | 2/1235 | 16/10880 | 0.556664280079825 | 0.999997914989212 | 0.999997914989212 | BAX/CD74 | 2 | FALSE | FALSE |
| robust_up | BP | GO:0007588 | excretion | 2/1235 | 16/10880 | 0.556664280079825 | 0.999997914989212 | 0.999997914989212 | MDK/ABCG2 | 2 | FALSE | FALSE |
| robust_up | BP | GO:0010649 | regulation of cell communication by electrical coupling | 2/1235 | 16/10880 | 0.556664280079825 | 0.999997914989212 | 0.999997914989212 | IRX3/TBX5 | 2 | FALSE | FALSE |
| robust_up | BP | GO:0010759 | positive regulation of macrophage chemotaxis | 2/1235 | 16/10880 | 0.556664280079825 | 0.999997914989212 | 0.999997914989212 | IL34/MDK | 2 | FALSE | FALSE |
| robust_up | BP | GO:0015693 | magnesium ion transport | 2/1235 | 16/10880 | 0.556664280079825 | 0.999997914989212 | 0.999997914989212 | TUSC3/CNNM4 | 2 | FALSE | FALSE |
| robust_up | BP | GO:0031643 | positive regulation of myelination | 2/1235 | 16/10880 | 0.556664280079825 | 0.999997914989212 | 0.999997914989212 | TENM4/ITGAX | 2 | FALSE | FALSE |
| robust_up | BP | GO:0032682 | negative regulation of chemokine production | 2/1235 | 16/10880 | 0.556664280079825 | 0.999997914989212 | 0.999997914989212 | OAS3/OAS1 | 2 | FALSE | FALSE |
| robust_up | BP | GO:0034349 | glial cell apoptotic process | 2/1235 | 16/10880 | 0.556664280079825 | 0.999997914989212 | 0.999997914989212 | TRAF2/CASP9 | 2 | FALSE | FALSE |
| robust_up | BP | GO:0042462 | eye photoreceptor cell development | 2/1235 | 16/10880 | 0.556664280079825 | 0.999997914989212 | 0.999997914989212 | THY1/PRDM1 | 2 | FALSE | FALSE |
| robust_up | BP | GO:0043931 | ossification involved in bone maturation | 2/1235 | 16/10880 | 0.556664280079825 | 0.999997914989212 | 0.999997914989212 | EXT1/IFT80 | 2 | FALSE | FALSE |
| robust_up | BP | GO:0045063 | T-helper 1 cell differentiation | 2/1235 | 16/10880 | 0.556664280079825 | 0.999997914989212 | 0.999997914989212 | SPN/STAT4 | 2 | FALSE | FALSE |
| robust_up | BP | GO:0060039 | pericardium development | 2/1235 | 16/10880 | 0.556664280079825 | 0.999997914989212 | 0.999997914989212 | HAND2/TBX5 | 2 | FALSE | FALSE |
| robust_up | BP | GO:0060065 | uterus development | 2/1235 | 16/10880 | 0.556664280079825 | 0.999997914989212 | 0.999997914989212 | MYOCD/ESR1 | 2 | FALSE | FALSE |

| set | ONTOLOGY | ID | Description | GeneRatio | BgRatio | pvalue | p.adjust | qvalue | geneID | Count | contains_NPPA | contains_NPPB |
|---|---|---|---|---|---|---|---|---|---|---|---|---|
| robust_up | BP | GO:0060392 | negative regulation of SMAD protein signal transduction | 2/1235 | 16/10880 | 0.556664280079825 | 0.999997914989212 | 0.999997914989212 | PMEPA1/PIN1 | 2 | FALSE | FALSE |
| robust_up | BP | GO:0071391 | cellular response to estrogen stimulus | 2/1235 | 16/10880 | 0.556664280079825 | 0.999997914989212 | 0.999997914989212 | ESR1/PELP1 | 2 | FALSE | FALSE |
| robust_up | BP | GO:1902644 | tertiary alcohol metabolic process | 2/1235 | 16/10880 | 0.556664280079825 | 0.999997914989212 | 0.999997914989212 | CYP11A1/CBR4 | 2 | FALSE | FALSE |
| robust_up | BP | GO:1905874 | regulation of postsynaptic density organization | 2/1235 | 16/10880 | 0.556664280079825 | 0.999997914989212 | 0.999997914989212 | IL1RAP/SLC30A1 | 2 | FALSE | FALSE |
| robust_up | BP | GO:2001224 | positive regulation of neuron migration | 2/1235 | 16/10880 | 0.556664280079825 | 0.999997914989212 | 0.999997914989212 | MDK/ARHGEF2 | 2 | FALSE | FALSE |
| robust_up | BP | GO:0030217 | T cell differentiation | 23/1235 | 205/10880 | 0.557246725284572 | 0.999997914989212 | 0.999997914989212 | SPN/STAT4/TCF7/RABL3/PRDM1/ADAM8/PTPRC/MDK/S | 23 | FALSE | FALSE |
| robust_up | BP | GO:0039531 | regulation of cytoplasmic pattern recognition receptor s | 12/1235 | 107/10880 | 0.56344409865352 | 0.999997914989212 | 0.999997914989212 | NLRX1/PCBP2/LYPLAL1/ATAT1/DDX60/KCNK13/C1QBP/ | 12 | FALSE | FALSE |
| robust_up | BP | GO:0070646 | protein modification by small protein removal | 12/1235 | 107/10880 | 0.56344409865352 | 0.999997914989212 | 0.999997914989212 | COPS7B/USP30/COPS4/UCHL1/USP20/USP11/USP4/DNA | 12 | FALSE | FALSE |
| robust_up | BP | GO:0050729 | positive regulation of inflammatory response | 11/1235 | 98/10880 | 0.563479078383022 | 0.999997914989212 | 0.999997914989212 | GBP1/ADAM8/GNA14/NAPEPLD/MDK/SETD4/CASP1/CA | 11 | FALSE | FALSE |
| robust_up | BP | GO:0106106 | cold-induced thermogenesis | 13/1235 | 116/10880 | 0.563520241992497 | 0.999997914989212 | 0.999997914989212 | SFXN5/ARRDC3/GATM/DIO2/LAMA4/CNOT3/HDAC3/PR | 13 | FALSE | FALSE |
| robust_up | BP | GO:0006637 | acyl-CoA metabolic process | 9/1235 | 80/10880 | 0.564027424196567 | 0.999997914989212 | 0.999997914989212 | HSD17B12/PPCS/ACOT1/ACSL6/DLD/SIRT4/GPAM/CBR4 | 9 | FALSE | FALSE |
| robust_up | BP | GO:0035383 | thioester metabolic process | 9/1235 | 80/10880 | 0.564027424196567 | 0.999997914989212 | 0.999997914989212 | HSD17B12/PPCS/ACOT1/ACSL6/DLD/SIRT4/GPAM/CBR4 | 9 | FALSE | FALSE |
| robust_up | BP | GO:0051098 | regulation of binding | 9/1235 | 80/10880 | 0.564027424196567 | 0.999997914989212 | 0.999997914989212 | BAX/PEX19/EDF1/ITGA4/SUMO1/PARP9/STMN1/DNAJB | 9 | FALSE | FALSE |
| robust_up | BP | GO:0050679 | positive regulation of epithelial cell proliferation | 16/1235 | 143/10880 | 0.564204206801304 | 0.999997914989212 | 0.999997914989212 | SEMA5A/JAML/CCND1/HPN/ITGA4/APLN/WDR48/PDCD | 16 | FALSE | FALSE |
| robust_up | BP | GO:0008625 | extrinsic apoptotic signaling pathway via death domain | 8/1235 | 71/10880 | 0.56465456977527 | 0.999997914989212 | 0.999997914989212 | BAX/CRADD/CASP8/TMC8/BEX3/ARHGEF2/HMGB2/MO | 8 | FALSE | FALSE |
| robust_up | BP | GO:0060078 | regulation of postsynaptic membrane potential | 8/1235 | 71/10880 | 0.56465456977527 | 0.999997914989212 | 0.999997914989212 | GRM1/NOS1/P2RX6/ATXN1/RGS4/MEF2C/SNCA/TMEM[illegible] | 8 | FALSE | FALSE |
| robust_up | BP | GO:0043279 | response to alkaloid | 7/1235 | 62/10880 | 0.565641700236587 | 0.999997914989212 | 0.999997914989212 | PPP2R2A/HOMER2/RECQL5/MAPRE3/RGS4/SNCA/CASP | 7 | FALSE | FALSE |
| robust_up | BP | GO:0060261 | positive regulation of transcription initiation by RNA pol | 7/1235 | 62/10880 | 0.565641700236587 | 0.999997914989212 | 0.999997914989212 | MED11/MED18/PAXIP1/MED22/MED31/MED30/ZNHIT1 | 7 | FALSE | FALSE |
| robust_up | BP | GO:0060349 | bone morphogenesis | 7/1235 | 62/10880 | 0.565641700236587 | 0.999997914989212 | 0.999997914989212 | EXT1/SFRP4/FGFR3/MEF2C/CYP26B1/IFT80/COL27A1 | 7 | FALSE | FALSE |
| robust_up | BP | GO:0006457 | protein folding | 21/1235 | 188/10880 | 0.566179972278802 | 0.999997914989212 | 0.999997914989212 | ANP32E/TBCA/HSPB1/NPPA/LMAN2L/PEX19/WDR83OS/ | 21 | TRUE | FALSE |
| robust_up | BP | GO:0070661 | leukocyte proliferation | 23/1235 | 206/10880 | 0.567121650163616 | 0.999997914989212 | 0.999997914989212 | BAX/HPRT1/IL34/TNFRSF4/SPN/INPP5D/PTPRC/TSPAN | 23 | FALSE | FALSE |
| robust_up | BP | GO:0034766 | negative regulation of monoatomic ion transmembrane | 6/1235 | 53/10880 | 0.567151747915968 | 0.999997914989212 | 0.999997914989212 | CRBN/SUMO1/NOS1/RGS4/SLC30A1/BIN1 | 6 | FALSE | FALSE |
| robust_up | BP | GO:0051123 | RNA polymerase II preinitiation complex assembly | 6/1235 | 53/10880 | 0.567151747915968 | 0.999997914989212 | 0.999997914989212 | MED11/ESR1/MED18/MED22/MED31/MED30 | 6 | FALSE | FALSE |
| robust_up | BP | GO:0140962 | multicellular organismal-level chemical homeostasis | 6/1235 | 53/10880 | 0.567151747915968 | 0.999997914989212 | 0.999997914989212 | PRKACB/EXT1/FECH/OAS1/B2M/ITGB6 | 6 | FALSE | FALSE |
| robust_up | BP | GO:0141137 | positive regulation of gene expression, epigenetic | 6/1235 | 53/10880 | 0.567151747915968 | 0.999997914989212 | 0.999997914989212 | MYOCD/SIRT7/MEN1/BRD7/USP21/ZNHIT1 | 6 | FALSE | FALSE |
| robust_up | BP | GO:0045088 | regulation of innate immune response | 40/1235 | 358/10880 | 0.568594565107585 | 0.999997914989212 | 0.999997914989212 | NLRX1/PCBP2/ISG15/ADAM8/LYPLAL1/INPP5D/ATAT1/S | 40 | FALSE | FALSE |
| robust_up | BP | GO:0050709 | negative regulation of protein secretion | 5/1235 | 44/10880 | 0.569462379175905 | 0.999997914989212 | 0.999997914989212 | VSNL1/PFKL/SIRT4/PSMD9/RSAD2 | 5 | FALSE | FALSE |
| robust_up | BP | GO:0050918 | positive chemotaxis | 5/1235 | 44/10880 | 0.569462379175905 | 0.999997914989212 | 0.999997914989212 | SEMA5A/F3/VEGFC/HMGB2/ITGA2 | 5 | FALSE | FALSE |
| robust_up | BP | GO:0051496 | positive regulation of stress fiber assembly | 5/1235 | 44/10880 | 0.569462379175905 | 0.999997914989212 | 0.999997914989212 | APOA1/FHOD3/EVL/PAK1/LIMCH1 | 5 | FALSE | FALSE |
| robust_up | BP | GO:0071763 | nuclear membrane organization | 5/1235 | 44/10880 | 0.569462379175905 | 0.999997914989212 | 0.999997914989212 | VRK1/CDC25A/REEP4/NSFL1C/UBE2I | 5 | FALSE | FALSE |
| robust_up | BP | GO:2001238 | positive regulation of extrinsic apoptotic signaling path | 5/1235 | 44/10880 | 0.569462379175905 | 0.999997914989212 | 0.999997914989212 | PTPRC/ITM2C/INHBA/TRAF2/G0S2 | 5 | FALSE | FALSE |
| robust_up | BP | GO:0030201 | heparan sulfate proteoglycan metabolic process | 4/1235 | 35/10880 | 0.573091795945545 | 0.999997914989212 | 0.999997914989212 | EXT1/EXTL1/SGSH/XYLT2 | 4 | FALSE | FALSE |
| robust_up | BP | GO:0035337 | fatty-acyl-CoA metabolic process | 4/1235 | 35/10880 | 0.573091795945545 | 0.999997914989212 | 0.999997914989212 | HSD17B12/ACSL6/DLD/CBR4 | 4 | FALSE | FALSE |
| robust_up | BP | GO:0071825 | protein-lipid complex organization | 4/1235 | 35/10880 | 0.573091795945545 | 0.999997914989212 | 0.999997914989212 | PRKACB/APOA1/FECH/BIN1 | 4 | FALSE | FALSE |
| robust_up | BP | GO:0099622 | cardiac muscle cell membrane repolarization | 4/1235 | 35/10880 | 0.573091795945545 | 0.999997914989212 | 0.999997914989212 | SCN2B/NPPA/NOS1/KCNJ3 | 4 | TRUE | FALSE |
| robust_up | BP | GO:1904646 | cellular response to amyloid-beta | 4/1235 | 35/10880 | 0.573091795945545 | 0.999997914989212 | 0.999997914989212 | APOA1/ITGA4/LGMN/ATP1A3 | 4 | FALSE | FALSE |
| robust_up | BP | GO:0018205 | peptidyl-lysine modification | 12/1235 | 108/10880 | 0.576944845541976 | 0.999997914989212 | 0.999997914989212 | HMG20A/ATAT1/VIPAS39/SUMO1/METTL18/SIRT4/P3H | 12 | FALSE | FALSE |
| robust_up | BP | GO:0019079 | viral genome replication | 10/1235 | 90/10880 | 0.578422305653247 | 0.999997914989212 | 0.999997914989212 | PCBP2/PPIE/ISG15/OAS3/OAS1/OAS2/IFIT1/MX1/IFIH1/ | 10 | FALSE | FALSE |
| robust_up | BP | GO:0043473 | pigmentation | 10/1235 | 90/10880 | 0.578422305653247 | 0.999997914989212 | 0.999997914989212 | KIF13A/TYRP1/BAX/BBS2/BLOC1S5/POMC/BLOC1S4/ME | 10 | FALSE | FALSE |
| robust_up | BP | GO:0051224 | negative regulation of protein transport | 10/1235 | 90/10880 | 0.578422305653247 | 0.999997914989212 | 0.999997914989212 | MDFIC/VSNL1/LYPLAL1/PKIA/SUMO1/PFKL/HDAC3/SIR | 10 | FALSE | FALSE |
| robust_up | BP | GO:2001243 | negative regulation of intrinsic apoptotic signaling path | 10/1235 | 90/10880 | 0.578422305653247 | 0.999997914989212 | 0.999997914989212 | HSPB1/ARMC10/FZD1/IVNS1ABP/CLU/NOL3/ARHGEF2/ | 10 | FALSE | FALSE |
| robust_up | BP | GO:0002455 | humoral immune response mediated by circulating imm | 3/1235 | 26/10880 | 0.579143532044345 | 0.999997914989212 | 0.999997914989212 | PTPRC/C1QBP/CLU | 3 | FALSE | FALSE |
| robust_up | BP | GO:0002474 | antigen processing and presentation of peptide antigen [illegible] | 3/1235 | 26/10880 | 0.579143532044345 | 0.999997914989212 | 0.999997914989212 | B2M/LGMN/HLA-B | 3 | FALSE | FALSE |
| robust_up | BP | GO:0002861 | regulation of inflammatory response to antigenic stimul | 3/1235 | 26/10880 | 0.579143532044345 | 0.999997914989212 | 0.999997914989212 | SPN/PSMB4/PLK2 | 3 | FALSE | FALSE |
| robust_up | BP | GO:0032367 | intracellular cholesterol transport | 3/1235 | 26/10880 | 0.579143532044345 | 0.999997914989212 | 0.999997914989212 | VPS52/ARV1/SCP2 | 3 | FALSE | FALSE |
| robust_up | BP | GO:0032965 | regulation of collagen biosynthetic process | 3/1235 | 26/10880 | 0.579143532044345 | 0.999997914989212 | 0.999997914989212 | CBX8/INHBA/ITGA2 | 3 | FALSE | FALSE |
| robust_up | BP | GO:0045116 | protein neddylation | 3/1235 | 26/10880 | 0.579143532044345 | 0.999997914989212 | 0.999997914989212 | COPS7B/COPS4/RBX1 | 3 | FALSE | FALSE |
| robust_up | BP | GO:0046189 | phenol-containing compound biosynthetic process | 3/1235 | 26/10880 | 0.579143532044345 | 0.999997914989212 | 0.999997914989212 | TYRP1/HAND2/SNCA | 3 | FALSE | FALSE |
| robust_up | BP | GO:0060043 | regulation of cardiac muscle cell proliferation | 3/1235 | 26/10880 | 0.579143532044345 | 0.999997914989212 | 0.999997914989212 | MEF2C/TBX5/CCNB1 | 3 | FALSE | FALSE |
| robust_up | BP | GO:0060421 | positive regulation of heart growth | 3/1235 | 26/10880 | 0.579143532044345 | 0.999997914989212 | 0.999997914989212 | MEF2C/TBX5/CCNB1 | 3 | FALSE | FALSE |
| robust_up | BP | GO:0071353 | cellular response to interleukin-4 | 3/1235 | 26/10880 | 0.579143532044345 | 0.999997914989212 | 0.999997914989212 | TCF7/PARP14/PTPRC | 3 | FALSE | FALSE |
| robust_up | BP | GO:0071425 | hematopoietic stem cell proliferation | 3/1235 | 26/10880 | 0.579143532044345 | 0.999997914989212 | 0.999997914989212 | SHB/BABAM1/NKAP | 3 | FALSE | FALSE |
| robust_up | BP | GO:0072337 | modified amino acid transport | 3/1235 | 26/10880 | 0.579143532044345 | 0.999997914989212 | 0.999997914989212 | SLC16A9/SLC6A13/SLC22A4 | 3 | FALSE | FALSE |
| robust_up | BP | GO:0099625 | ventricular cardiac muscle cell membrane repolarization | 3/1235 | 26/10880 | 0.579143532044345 | 0.999997914989212 | 0.999997914989212 | SCN2B/NOS1/KCNJ3 | 3 | FALSE | FALSE |
| robust_up | BP | GO:1900016 | negative regulation of cytokine production involved in | 3/1235 | 26/10880 | 0.579143532044345 | 0.999997914989212 | 0.999997914989212 | CHID1/CUEDC2/ADCY7 | 3 | FALSE | FALSE |
| robust_up | BP | GO:1902742 | apoptotic process involved in development | 3/1235 | 26/10880 | 0.579143532044345 | 0.999997914989212 | 0.999997914989212 | BAX/HAND2/BAK1 | 3 | FALSE | FALSE |
| robust_up | BP | GO:0048565 | digestive tract development | 9/1235 | 81/10880 | 0.579573436196436 | 0.999997914989212 | 0.999997914989212 | MYOCD/EXT1/PRDM1/VPS52/DACT1/CCDC40/KIT/CCNB | 9 | FALSE | FALSE |
| robust_up | BP | GO:0009791 | post-embryonic development | 8/1235 | 72/10880 | 0.581121890741507 | 0.999997914989212 | 0.999997914989212 | BAX/MYL2/PRDM1/ACADM/HMGN1/ALDH5A1/BAK1/ST | 8 | FALSE | FALSE |
| robust_up | BP | GO:0046330 | positive regulation of JNK cascade | 8/1235 | 72/10880 | 0.581121890741507 | 0.999997914989212 | 0.999997914989212 | MTURN/NRK/EDA2R/GADD45A/MBIP/DUSP19/FZD7/N[illegible] | 8 | FALSE | FALSE |
| robust_up | BP | GO:0006835 | dicarboxylic acid transport | 7/1235 | 63/10880 | 0.583216946332768 | 0.999997914989212 | 0.999997914989212 | GRM1/GFAP/SLC25A11/SLC26A6/TTYH2/SNCA/SLC38A6 | 7 | FALSE | FALSE |
| robust_up | BP | GO:0032612 | interleukin-1 production | 7/1235 | 63/10880 | 0.583216946332768 | 0.999997914989212 | 0.999997914989212 | HSPB1/APOA1/HDAC3/CASP1/CASP8/CARD8/NOD1 | 7 | FALSE | FALSE |
| robust_up | BP | GO:0032652 | regulation of interleukin-1 production | 7/1235 | 63/10880 | 0.583216946332768 | 0.999997914989212 | 0.999997914989212 | HSPB1/APOA1/HDAC3/CASP1/CASP8/CARD8/NOD1 | 7 | FALSE | FALSE |

| set | ONTOLOGY | ID | Description | GeneRatio | BgRatio | pvalue | p.adjust | qvalue | geneID | Count | contains_NPPA | contains_NPPB |
|---|---|---|---|---|---|---|---|---|---|---|---|---|
| robust_up | BP | GO:0070227 | lymphocyte apoptotic process | 7/1235 | 63/10880 | 0.583216946332768 | 0.999997914989212 | 0.999997914989212 | BAX/ADAM8/BAK1/BBC3/GPAM/CD74/LMBR1L | 7 | FALSE | FALSE |
| robust_up | BP | GO:0032611 | interleukin-1 beta production | 6/1235 | 54/10880 | 0.586094354319884 | 0.999997914989212 | 0.999997914989212 | HSPB1/APOA1/CASP1/CASP8/CARD8/NOD1 | 6 | FALSE | FALSE |
| robust_up | BP | GO:0032651 | regulation of interleukin-1 beta production | 6/1235 | 54/10880 | 0.586094354319884 | 0.999997914989212 | 0.999997914989212 | HSPB1/APOA1/CASP1/CASP8/CARD8/NOD1 | 6 | FALSE | FALSE |
| robust_up | BP | GO:0140115 | export across plasma membrane | 6/1235 | 54/10880 | 0.586094354319884 | 0.999997914989212 | 0.999997914989212 | NPPA/SLC30A1/ABCG2/OSCP1/FXYD1/ATP1A3 | 6 | TRUE | FALSE |
| robust_up | BP | GO:1902807 | negative regulation of cell cycle G1/S phase transition | 6/1235 | 54/10880 | 0.586094354319884 | 0.999997914989212 | 0.999997914989212 | CCND1/RPS27L/PRMT2/DACT1/INHBA/BRD7 | 6 | FALSE | FALSE |
| robust_up | BP | GO:0043549 | regulation of kinase activity | 21/1235 | 190/10880 | 0.5865909453025 | 0.999997914989212 | 0.999997914989212 | UNC119/NPPA/THY1/PKIA/NLRC5/PTPRC/CDC25A/SRCI | 21 | TRUE | FALSE |
| robust_up | BP | GO:0048167 | regulation of synaptic plasticity | 16/1235 | 145/10880 | 0.587520320153212 | 0.999997914989212 | 0.999997914989212 | NCDN/CAMK2B/BRSK1/GFAP/MME/C22orf39/CAMK2A/ | 16 | FALSE | FALSE |
| robust_up | BP | GO:0097193 | intrinsic apoptotic signaling pathway | 29/1235 | 262/10880 | 0.587605200902742 | 0.999997914989212 | 0.999997914989212 | BAX/HSPB1/EDA2R/RPS27L/ARMC10/FZD1/IFI6/IFI27 | 29 | FALSE | FALSE |
| robust_up | BP | GO:0001764 | neuron migration | 15/1235 | 136/10880 | 0.587978699858252 | 0.999997914989212 | 0.999997914989212 | VRK1/BAX/CAMK2B/ULK4/GPR173/MDK/KIAA0319L/C | 15 | FALSE | FALSE |
| robust_up | BP | GO:0055002 | striated muscle cell development | 15/1235 | 136/10880 | 0.587978699858252 | 0.999997914989212 | 0.999997914989212 | HDAC9/RGS2/NPPA/FHOD3/MYL2/TMEM182/PGM5/RG | 15 | TRUE | FALSE |
| robust_up | BP | GO:1990845 | adaptive thermogenesis | 14/1235 | 127/10880 | 0.588569829727633 | 0.999997914989212 | 0.999997914989212 | SFXN5/SORL1/ARRDC3/GATM/DIO2/LAMA4/CNOT3/HD | 14 | FALSE | FALSE |
| robust_up | BP | GO:0051147 | regulation of muscle cell differentiation | 13/1235 | 118/10880 | 0.589321552999309 | 0.999997914989212 | 0.999997914989212 | HDAC9/MYOCD/RGS2/RGS4/PAK1/HDAC3/EFEMP2/AKI[illegible] | 13 | FALSE | FALSE |
| robust_up | BP | GO:0030520 | estrogen receptor signaling pathway | 5/1235 | 45/10880 | 0.590151771459704 | 0.999997914989212 | 0.999997914989212 | TRIP4/ESR1/PAK1/TADA3/SKP2 | 5 | FALSE | FALSE |
| robust_up | BP | GO:0070228 | regulation of lymphocyte apoptotic process | 5/1235 | 45/10880 | 0.590151771459704 | 0.999997914989212 | 0.999997914989212 | BAX/ADAM8/BBC3/GPAM/CD74 | 5 | FALSE | FALSE |
| robust_up | BP | GO:0071385 | cellular response to glucocorticoid stimulus | 5/1235 | 45/10880 | 0.590151771459704 | 0.999997914989212 | 0.999997914989212 | FECH/NR3C1/CASP9/SRD5A1/MT-ND3 | 5 | FALSE | FALSE |
| robust_up | BP | GO:1905330 | regulation of morphogenesis of an epithelium | 5/1235 | 45/10880 | 0.590151771459704 | 0.999997914989212 | 0.999997914989212 | MAGED1/ITGAX/ESR1/MDK/FGF1 | 5 | FALSE | FALSE |
| robust_up | BP | GO:0000425 | pexophagy | 2/1235 | 17/10880 | 0.590521046795942 | 0.999997914989212 | 0.999997914989212 | USP30/PEX12 | 2 | FALSE | FALSE |
| robust_up | BP | GO:0001773 | myeloid dendritic cell activation | 2/1235 | 17/10880 | 0.590521046795942 | 0.999997914989212 | 0.999997914989212 | TSPAN32/ITGB6 | 2 | FALSE | FALSE |
| robust_up | BP | GO:0002021 | response to dietary excess | 2/1235 | 17/10880 | 0.590521046795942 | 0.999997914989212 | 0.999997914989212 | SORL1/OMA1 | 2 | FALSE | FALSE |
| robust_up | BP | GO:0002115 | store-operated calcium entry | 2/1235 | 17/10880 | 0.590521046795942 | 0.999997914989212 | 0.999997914989212 | ORAI3/HOMER2 | 2 | FALSE | FALSE |
| robust_up | BP | GO:0002295 | T-helper cell lineage commitment | 2/1235 | 17/10880 | 0.590521046795942 | 0.999997914989212 | 0.999997914989212 | SPN/LGALS1 | 2 | FALSE | FALSE |
| robust_up | BP | GO:0008298 | intracellular mRNA localization | 2/1235 | 17/10880 | 0.590521046795942 | 0.999997914989212 | 0.999997914989212 | BICD1/FUBP3 | 2 | FALSE | FALSE |
| robust_up | BP | GO:0030242 | autophagy of peroxisome | 2/1235 | 17/10880 | 0.590521046795942 | 0.999997914989212 | 0.999997914989212 | USP30/PEX12 | 2 | FALSE | FALSE |
| robust_up | BP | GO:0030859 | polarized epithelial cell differentiation | 2/1235 | 17/10880 | 0.590521046795942 | 0.999997914989212 | 0.999997914989212 | TTC8/IFT20 | 2 | FALSE | FALSE |
| robust_up | BP | GO:0032495 | response to muramyl dipeptide | 2/1235 | 17/10880 | 0.590521046795942 | 0.999997914989212 | 0.999997914989212 | ARHGEF2/NOD1 | 2 | FALSE | FALSE |
| robust_up | BP | GO:0035455 | response to interferon-alpha | 2/1235 | 17/10880 | 0.590521046795942 | 0.999997914989212 | 0.999997914989212 | OAS1/MX2 | 2 | FALSE | FALSE |
| robust_up | BP | GO:0035458 | cellular response to interferon-beta | 2/1235 | 17/10880 | 0.590521046795942 | 0.999997914989212 | 0.999997914989212 | OAS1/CAMK2A | 2 | FALSE | FALSE |
| robust_up | BP | GO:0035590 | purinergic nucleotide receptor signaling pathway | 2/1235 | 17/10880 | 0.590521046795942 | 0.999997914989212 | 0.999997914989212 | P2RX6/P2RY8 | 2 | FALSE | FALSE |
| robust_up | BP | GO:0036336 | dendritic cell migration | 2/1235 | 17/10880 | 0.590521046795942 | 0.999997914989212 | 0.999997914989212 | EXT1/C1QBP | 2 | FALSE | FALSE |
| robust_up | BP | GO:0045039 | protein insertion into mitochondrial inner membrane | 2/1235 | 17/10880 | 0.590521046795942 | 0.999997914989212 | 0.999997914989212 | COX18/TIMM29 | 2 | FALSE | FALSE |
| robust_up | BP | GO:0046112 | nucleobase biosynthetic process | 2/1235 | 17/10880 | 0.590521046795942 | 0.999997914989212 | 0.999997914989212 | HPRT1/DHODH | 2 | FALSE | FALSE |
| robust_up | BP | GO:0046426 | negative regulation of receptor signaling pathway via JA | 2/1235 | 17/10880 | 0.590521046795942 | 0.999997914989212 | 0.999997914989212 | PARP14/PTPRC | 2 | FALSE | FALSE |
| robust_up | BP | GO:0046596 | regulation of viral entry into host cell | 2/1235 | 17/10880 | 0.590521046795942 | 0.999997914989212 | 0.999997914989212 | CD74/LGALS1 | 2 | FALSE | FALSE |
| robust_up | BP | GO:0046628 | positive regulation of insulin receptor signaling pathway | 2/1235 | 17/10880 | 0.590521046795942 | 0.999997914989212 | 0.999997914989212 | SORL1/PAK1 | 2 | FALSE | FALSE |
| robust_up | BP | GO:0048333 | mesodermal cell differentiation | 2/1235 | 17/10880 | 0.590521046795942 | 0.999997914989212 | 0.999997914989212 | INHBA/ITGA2 | 2 | FALSE | FALSE |
| robust_up | BP | GO:0060142 | regulation of syncytium formation by plasma membrane | 2/1235 | 17/10880 | 0.590521046795942 | 0.999997914989212 | 0.999997914989212 | CXCL9/TMEM182 | 2 | FALSE | FALSE |
| robust_up | BP | GO:0071459 | protein localization to chromosome, centromeric region | 2/1235 | 17/10880 | 0.590521046795942 | 0.999997914989212 | 0.999997914989212 | BOD1/MIS18A | 2 | FALSE | FALSE |
| robust_up | BP | GO:1900119 | positive regulation of execution phase of apoptosis | 2/1235 | 17/10880 | 0.590521046795942 | 0.999997914989212 | 0.999997914989212 | CASP8/CASP9 | 2 | FALSE | FALSE |
| robust_up | BP | GO:1904996 | positive regulation of leukocyte adhesion to vascular en[illegible] | 2/1235 | 17/10880 | 0.590521046795942 | 0.999997914989212 | 0.999997914989212 | ITGA4/MDK | 2 | FALSE | FALSE |
| robust_up | BP | GO:2000773 | negative regulation of cellular senescence | 2/1235 | 17/10880 | 0.590521046795942 | 0.999997914989212 | 0.999997914989212 | ZKSCAN3/PLK2 | 2 | FALSE | FALSE |
| robust_up | BP | GO:0050806 | positive regulation of synaptic transmission | 11/1235 | 100/10880 | 0.591462808575455 | 0.999997914989212 | 0.999997914989212 | CAMK2B/GFAP/MME/C22orf39/ADAM22/CAMK2A/PTN | 11 | FALSE | FALSE |
| robust_up | BP | GO:0048144 | fibroblast proliferation | 10/1235 | 91/10880 | 0.592964564221694 | 0.999997914989212 | 0.999997914989212 | BAX/FBXO4/DPH1/ECD/ESR1/TP53INP1/CCNB1/PARP10 | 10 | FALSE | FALSE |
| robust_up | BP | GO:0071887 | leukocyte apoptotic process | 10/1235 | 91/10880 | 0.592964564221694 | 0.999997914989212 | 0.999997914989212 | BAX/ADAM8/IRF7/BAK1/MEF2C/BBC3/GPAM/CASP9/CD | 10 | FALSE | FALSE |
| robust_up | BP | GO:0044283 | small molecule biosynthetic process | 48/1235 | 433/10880 | 0.593989710713538 | 0.999997914989212 | 0.999997914989212 | PYCR2/HSD17B12/APOA1/HPRT1/EHHADH/DNPH1/ALD[illegible] | 48 | FALSE | FALSE |
| robust_up | BP | GO:0046660 | female sex differentiation | 9/1235 | 82/10880 | 0.594864780781685 | 0.999997914989212 | 0.999997914989212 | BAX/GAS2/ESR1/SOD1/GNRH1/INHBA/BAK1/KIT/SRD5A | 9 | FALSE | FALSE |
| robust_up | BP | GO:0009994 | oocyte differentiation | 4/1235 | 36/10880 | 0.596122832968238 | 0.999997914989212 | 0.999997914989212 | RAB24/SHB/PABPC1L/CCNB1 | 4 | FALSE | FALSE |
| robust_up | BP | GO:0048599 | oocyte development | 4/1235 | 36/10880 | 0.596122832968238 | 0.999997914989212 | 0.999997914989212 | RAB24/SHB/PABPC1L/CCNB1 | 4 | FALSE | FALSE |
| robust_up | BP | GO:0051966 | regulation of synaptic transmission, glutamatergic | 4/1235 | 36/10880 | 0.596122832968238 | 0.999997914989212 | 0.999997914989212 | FRRS1L/GRM1/HOMER2/MEF2C | 4 | FALSE | FALSE |
| robust_up | BP | GO:0071868 | cellular response to monoamine stimulus | 4/1235 | 36/10880 | 0.596122832968238 | 0.999997914989212 | 0.999997914989212 | APLP1/GNA14/RGS4/SRD5A1 | 4 | FALSE | FALSE |
| robust_up | BP | GO:0090317 | negative regulation of intracellular protein transport | 4/1235 | 36/10880 | 0.596122832968238 | 0.999997914989212 | 0.999997914989212 | MDFIC/PKIA/SUMO1/HDAC3 | 4 | FALSE | FALSE |
| robust_up | BP | GO:0120033 | negative regulation of plasma membrane bounded cell p | 4/1235 | 36/10880 | 0.596122832968238 | 0.999997914989212 | 0.999997914989212 | LIMK2/EVL/KIF24/ODF2L | 4 | FALSE | FALSE |
| robust_up | BP | GO:1900026 | positive regulation of substrate adhesion-dependent cell | 4/1235 | 36/10880 | 0.596122832968238 | 0.999997914989212 | 0.999997914989212 | APOA1/C1QBP/MDK/CIB1 | 4 | FALSE | FALSE |
| robust_up | BP | GO:1905898 | positive regulation of response to endoplasmic reticulum | 4/1235 | 36/10880 | 0.596122832968238 | 0.999997914989212 | 0.999997914989212 | BAX/BAK1/BBC3/UBQLN2 | 4 | FALSE | FALSE |
| robust_up | BP | GO:0098655 | monoatomic cation transmembrane transport | 55/1235 | 496/10880 | 0.596791276453224 | 0.999997914989212 | 0.999997914989212 | SCN2B/BAX/NPPA/SLC25A27/COX7A2L/THY1/ORAI3/N | 55 | TRUE | FALSE |
| robust_up | BP | GO:0007416 | synapse assembly | 20/1235 | 182/10880 | 0.596943964636914 | 0.999997914989212 | 0.999997914989212 | COLQ/LIN7B/IL1RAP/PCDHB14/PLXNC1/FZD1/GABRE/P | 20 | FALSE | FALSE |
| robust_up | BP | GO:0022618 | protein-RNA complex assembly | 20/1235 | 182/10880 | 0.596943964636914 | 0.999997914989212 | 0.999997914989212 | SCAF11/RPS27L/SNRPB2/SF3B6/EIF2D/DENR/DDX39B | 20 | FALSE | FALSE |
| robust_up | BP | GO:0043502 | regulation of muscle adaptation | 8/1235 | 73/10880 | 0.597291800433446 | 0.999997914989212 | 0.999997914989212 | RGS2/CAMK2B/TNNI1/APLN/RGS4/PAK1/NOL3/HAND2 | 8 | FALSE | FALSE |
| robust_up | BP | GO:0048145 | regulation of fibroblast proliferation | 8/1235 | 73/10880 | 0.597291800433446 | 0.999997914989212 | 0.999997914989212 | BAX/FBXO4/ESR1/TP53INP1/CCNB1/PARP10/CD74/MED | 8 | FALSE | FALSE |
| robust_up | BP | GO:0071806 | protein transmembrane transport | 8/1235 | 73/10880 | 0.597291800433446 | 0.999997914989212 | 0.999997914989212 | SEC61A2/PEX1/PAM16/PEX12/TRAM1L1/GRPEL2/TOM[illegible] | 8 | FALSE | FALSE |
| robust_up | BP | GO:0007051 | spindle organization | 17/1235 | 155/10880 | 0.598312182165689 | 0.999997914989212 | 0.999997914989212 | MZT1/SKA2/KATNAL2/PARP3/DCTN6/LIMK2/PTPA/MAP | 17 | FALSE | FALSE |
| robust_up | BP | GO:0046209 | nitric oxide metabolic process | 7/1235 | 64/10880 | 0.600436964195205 | 0.999997914989212 | 0.999997914989212 | DYNLL1/CYB5B/NOS1/DDAH2/ESR1/CLU/ACVR2A | 7 | FALSE | FALSE |
| robust_up | BP | GO:1902904 | negative regulation of supramolecular fiber organization | 14/1235 | 128/10880 | 0.600786482594853 | 0.999997914989212 | 0.999997914989212 | PFDN4/PFDN2/STMN1/CLU/MID1/EML2/PHLDB2/CIB1/[illegible] | 14 | FALSE | FALSE |

| set | ONTOLOGY | ID | Description | GeneRatio | BgRatio | pvalue | p.adjust | qvalue | geneID | Count | contains_NPPA | contains_NPPB |
|---|---|---|---|---|---|---|---|---|---|---|---|---|
| robust_up | BP | GO:0048813 | dendrite morphogenesis | 12/1235 | 110/10880 | 0.60340793994332 | 0.999997914989212 | 0.999997914989212 | CAMK2B/HPRT1/MAP6/MAPRE3/SLC30A1/KIF1A/SRCIN | 12 | FALSE | FALSE |
| robust_up | BP | GO:0002720 | positive regulation of cytokine production involved in | 6/1235 | 55/10880 | 0.60460002746796 | 0.999997914989212 | 0.999997914989212 | B2M/RSAD2/TRAF2/KIT/NOD1/CD74 | 6 | FALSE | FALSE |
| robust_up | BP | GO:0007127 | meiosis I | 6/1235 | 55/10880 | 0.60460002746796 | 0.999997914989212 | 0.999997914989212 | MYBL1/AGO4/SIRT7/MAEL/MCMDC2/SLX4 | 6 | FALSE | FALSE |
| robust_up | BP | GO:0060079 | excitatory postsynaptic potential | 6/1235 | 55/10880 | 0.60460002746796 | 0.999997914989212 | 0.999997914989212 | P2RX6/ATXN1/RGS4/MEF2C/SNCA/TMEM25 | 6 | FALSE | FALSE |
| robust_up | BP | GO:0032102 | negative regulation of response to external stimulus | 29/1235 | 264/10880 | 0.604766783596018 | 0.999997914989212 | 0.999997914989212 | SEMA5A/NLRX1/APOA1/PCBP2/SPN/ISG15/PSMB4/INPP | 29 | FALSE | FALSE |
| robust_up | BP | GO:0002696 | positive regulation of leukocyte activation | 26/1235 | 237/10880 | 0.605088669151019 | 0.999997914989212 | 0.999997914989212 | THY1/TNFRSF4/SPN/ADAM8/INPP5D/PTPRC/MDK/B2M/ | 26 | FALSE | FALSE |
| robust_up | BP | GO:0050852 | T cell receptor signaling pathway | 11/1235 | 101/10880 | 0.605147457533436 | 0.999997914989212 | 0.999997914989212 | THY1/GBP1/INPP5D/FYB1/PTPRC/BTN2A1/KHDRBS1/E | 11 | FALSE | FALSE |
| robust_up | BP | GO:0001893 | maternal placenta development | 3/1235 | 27/10880 | 0.605548540237938 | 0.999997914989212 | 0.999997914989212 | PRDM1/PRDX3/PTN | 3 | FALSE | FALSE |
| robust_up | BP | GO:0006221 | pyrimidine nucleotide biosynthetic process | 3/1235 | 27/10880 | 0.605548540237938 | 0.999997914989212 | 0.999997914989212 | CMPK2/DHODH/NME5 | 3 | FALSE | FALSE |
| robust_up | BP | GO:0006779 | porphyrin-containing compound biosynthetic process | 3/1235 | 27/10880 | 0.605548540237938 | 0.999997914989212 | 0.999997914989212 | FECH/TMEM14C/FLVCR1 | 3 | FALSE | FALSE |
| robust_up | BP | GO:0010765 | positive regulation of sodium ion transport | 3/1235 | 27/10880 | 0.605548540237938 | 0.999997914989212 | 0.999997914989212 | SCN2B/NOS1/FXYD1 | 3 | FALSE | FALSE |
| robust_up | BP | GO:0014904 | myotube cell development | 3/1235 | 27/10880 | 0.605548540237938 | 0.999997914989212 | 0.999997914989212 | HDAC9/TMEM182/DCAF8 | 3 | FALSE | FALSE |
| robust_up | BP | GO:0032350 | regulation of hormone metabolic process | 3/1235 | 27/10880 | 0.605548540237938 | 0.999997914989212 | 0.999997914989212 | HPN/CLCN2/NR3C1 | 3 | FALSE | FALSE |
| robust_up | BP | GO:0033014 | tetrapyrrole biosynthetic process | 3/1235 | 27/10880 | 0.605548540237938 | 0.999997914989212 | 0.999997914989212 | FECH/TMEM14C/FLVCR1 | 3 | FALSE | FALSE |
| robust_up | BP | GO:0035886 | vascular associated smooth muscle cell differentiation | 3/1235 | 27/10880 | 0.605548540237938 | 0.999997914989212 | 0.999997914989212 | MYOCD/EFEMP2/KIT | 3 | FALSE | FALSE |
| robust_up | BP | GO:0090313 | regulation of protein targeting to membrane | 3/1235 | 27/10880 | 0.605548540237938 | 0.999997914989212 | 0.999997914989212 | PAK1/MIEF2/CIB1 | 3 | FALSE | FALSE |
| robust_up | BP | GO:0140353 | lipid export from cell | 3/1235 | 27/10880 | 0.605548540237938 | 0.999997914989212 | 0.999997914989212 | POMC/CRY2/INHBA | 3 | FALSE | FALSE |
| robust_up | BP | GO:2000819 | regulation of nucleotide-excision repair | 3/1235 | 27/10880 | 0.605548540237938 | 0.999997914989212 | 0.999997914989212 | RAD52/SMARCE1/BRD7 | 3 | FALSE | FALSE |
| robust_up | BP | GO:0030038 | contractile actin filament bundle assembly | 10/1235 | 92/10880 | 0.60727054959334 | 0.999997914989212 | 0.999997914989212 | APOA1/FHOD3/TTC8/EVL/PAK1/STMN1/PHLDB2/KCTD1 | 10 | FALSE | FALSE |
| robust_up | BP | GO:0043149 | stress fiber assembly | 10/1235 | 92/10880 | 0.60727054959334 | 0.999997914989212 | 0.999997914989212 | APOA1/FHOD3/TTC8/EVL/PAK1/STMN1/PHLDB2/KCTD1 | 10 | FALSE | FALSE |
| robust_up | BP | GO:0055123 | digestive system development | 10/1235 | 92/10880 | 0.60727054959334 | 0.999997914989212 | 0.999997914989212 | MYOCD/EXT1/PRDM1/VPS52/DACT1/CCDC40/WLS/KIT/ | 10 | FALSE | FALSE |
| robust_up | BP | GO:0045445 | myoblast differentiation | 9/1235 | 83/10880 | 0.609885377101248 | 0.999997914989212 | 0.999997914989212 | MYOCD/CXCL9/EID2B/TRIP4/TMEM182/SMARCE1/MEF2 | 9 | FALSE | FALSE |
| robust_up | BP | GO:0050671 | positive regulation of lymphocyte proliferation | 9/1235 | 83/10880 | 0.609885377101248 | 0.999997914989212 | 0.999997914989212 | TNFRSF4/SPN/PTPRC/CCDC88B/HLA-DMB/MEF2C/GPAM | 9 | FALSE | FALSE |
| robust_up | BP | GO:0110020 | regulation of actomyosin structure organization | 9/1235 | 83/10880 | 0.609885377101248 | 0.999997914989212 | 0.999997914989212 | APOA1/FHOD3/TTC8/EVL/PAK1/STMN1/PHLDB2/CGNL1 | 9 | FALSE | FALSE |
| robust_up | BP | GO:0007528 | neuromuscular junction development | 5/1235 | 46/10880 | 0.610281821050269 | 0.999997914989212 | 0.999997914989212 | COLQ/COL4A5/LIN7B/CACNA2D2/AGRN | 5 | FALSE | FALSE |
| robust_up | BP | GO:0031297 | replication fork processing | 5/1235 | 46/10880 | 0.610281821050269 | 0.999997914989212 | 0.999997914989212 | RECQL/DYNLL1/HLTF/SETMAR/PRIMPOL | 5 | FALSE | FALSE |
| robust_up | BP | GO:0043405 | regulation of MAP kinase activity | 5/1235 | 46/10880 | 0.610281821050269 | 0.999997914989212 | 0.999997914989212 | NPPA/FGF1/CDK5RAP3/TRAF2/STK38 | 5 | TRUE | FALSE |
| robust_up | BP | GO:0045428 | regulation of nitric oxide biosynthetic process | 5/1235 | 46/10880 | 0.610281821050269 | 0.999997914989212 | 0.999997914989212 | DYNLL1/DDAH2/ESR1/CLU/ACVR2A | 5 | FALSE | FALSE |
| robust_up | BP | GO:0062207 | regulation of pattern recognition receptor signaling pat | 16/1235 | 147/10880 | 0.610314015258059 | 0.999997914989212 | 0.999997914989212 | NLRX1/PCBP2/LYPLAL1/ATAT1/DDX60/KCNK13/ESR1/C | 16 | FALSE | FALSE |
| robust_up | BP | GO:0015980 | energy derivation by oxidation of organic compounds | 38/1235 | 346/10880 | 0.612789308492824 | 0.999997914989212 | 0.999997914989212 | COX7A2L/NDUFB8/NDUFV3/PPP1R3C/ACADM/XPO4/PF | 38 | FALSE | FALSE |
| robust_up | BP | GO:2000278 | regulation of DNA biosynthetic process | 8/1235 | 74/10880 | 0.613146093307538 | 0.999997914989212 | 0.999997914989212 | MEAF6/PARP3/FBXO4/RFC4/SMOC2/HNRNPD/POLG2/D | 8 | FALSE | FALSE |
| robust_up | BP | GO:0007188 | adenylate cyclase-modulating G protein-coupled recepto | 13/1235 | 120/10880 | 0.614446859145378 | 0.999997914989212 | 0.999997914989212 | PRKACB/RGS2/GRM1/ARRDC3/CXCL9/APLP1/PRKAR2B | 13 | FALSE | FALSE |
| robust_up | BP | GO:0034764 | positive regulation of transmembrane transport | 13/1235 | 120/10880 | 0.614446859145378 | 0.999997914989212 | 0.999997914989212 | BAX/CLTCL1/NPPA/THY1/CXCL9/NOS1/TOR2A/FXYD1/B | 13 | TRUE | FALSE |
| robust_up | BP | GO:0014909 | smooth muscle cell migration | 7/1235 | 65/10880 | 0.617281029821103 | 0.999997914989212 | 0.999997914989212 | MYOCD/SORL1/PAK1/MDK/MEF2C/DOCK7/ITGA2 | 7 | FALSE | FALSE |
| robust_up | BP | GO:0016079 | synaptic vesicle exocytosis | 7/1235 | 65/10880 | 0.617281029821103 | 0.999997914989212 | 0.999997914989212 | CADPS/BRSK1/SNPH/EFR3A/PPFIA3/SNCA/NAPB | 7 | FALSE | FALSE |
| robust_up | BP | GO:0032206 | positive regulation of telomere maintenance | 7/1235 | 65/10880 | 0.617281029821103 | 0.999997914989212 | 0.999997914989212 | FBXO4/PNKP/HNRNPD/RUVBL1/TFPT/INO80C/SLX4 | 7 | FALSE | FALSE |
| robust_up | BP | GO:0048864 | stem cell development | 7/1235 | 65/10880 | 0.617281029821103 | 0.999997914989212 | 0.999997914989212 | SEMA5A/KLHL12/SEMA5B/PTPRC/PDCD6/HAND2/SEMA | 7 | FALSE | FALSE |
| robust_up | BP | GO:0070897 | transcription preinitiation complex assembly | 7/1235 | 65/10880 | 0.617281029821103 | 0.999997914989212 | 0.999997914989212 | MED11/ESR1/BRF2/MED18/MED22/MED31/MED30 | 7 | FALSE | FALSE |
| robust_up | BP | GO:1903533 | regulation of protein targeting | 7/1235 | 65/10880 | 0.617281029821103 | 0.999997914989212 | 0.999997914989212 | PAK1/MIEF2/UBL5/CIB1/TOMM7/HPS4/PARL | 7 | FALSE | FALSE |
| robust_up | BP | GO:0006778 | porphyrin-containing compound metabolic process | 4/1235 | 37/10880 | 0.618395462212644 | 0.999997914989212 | 0.999997914989212 | FECH/TMEM14C/FLVCR1/SLCO2B1 | 4 | FALSE | FALSE |
| robust_up | BP | GO:0031641 | regulation of myelination | 4/1235 | 37/10880 | 0.618395462212644 | 0.999997914989212 | 0.999997914989212 | TYMP/TENM4/ITGAX/PTN | 4 | FALSE | FALSE |
| robust_up | BP | GO:0035987 | endodermal cell differentiation | 4/1235 | 37/10880 | 0.618395462212644 | 0.999997914989212 | 0.999997914989212 | ITGA4/COL7A1/MMP15/INHBA | 4 | FALSE | FALSE |
| robust_up | BP | GO:0045663 | positive regulation of myoblast differentiation | 4/1235 | 37/10880 | 0.618395462212644 | 0.999997914989212 | 0.999997914989212 | CXCL9/SMARCE1/MEF2C/BRD7 | 4 | FALSE | FALSE |
| robust_up | BP | GO:0050771 | negative regulation of axonogenesis | 4/1235 | 37/10880 | 0.618395462212644 | 0.999997914989212 | 0.999997914989212 | SEMA5A/THY1/EPHA7/SEMA6C | 4 | FALSE | FALSE |
| robust_up | BP | GO:0050850 | positive regulation of calcium-mediated signaling | 4/1235 | 37/10880 | 0.618395462212644 | 0.999997914989212 | 0.999997914989212 | PTPRC/CAMTA1/CIB1/CHERP | 4 | FALSE | FALSE |
| robust_up | BP | GO:0001522 | pseudouridine synthesis | 2/1235 | 18/10880 | 0.622410783051439 | 0.999997914989212 | 0.999997914989212 | TRUB1/GAR1 | 2 | FALSE | FALSE |
| robust_up | BP | GO:0002082 | regulation of oxidative phosphorylation | 2/1235 | 18/10880 | 0.622410783051439 | 0.999997914989212 | 0.999997914989212 | UQCC2/SNCA | 2 | FALSE | FALSE |
| robust_up | BP | GO:0002320 | lymphoid progenitor cell differentiation | 2/1235 | 18/10880 | 0.622410783051439 | 0.999997914989212 | 0.999997914989212 | KIT/ZNHIT1 | 2 | FALSE | FALSE |
| robust_up | BP | GO:0006415 | translational termination | 2/1235 | 18/10880 | 0.622410783051439 | 0.999997914989212 | 0.999997914989212 | GFM2/RNF25 | 2 | FALSE | FALSE |
| robust_up | BP | GO:0006614 | SRP-dependent cotranslational protein targeting to me | 2/1235 | 18/10880 | 0.622410783051439 | 0.999997914989212 | 0.999997914989212 | SEC61A2/TRAM1L1 | 2 | FALSE | FALSE |
| robust_up | BP | GO:0007617 | mating behavior | 2/1235 | 18/10880 | 0.622410783051439 | 0.999997914989212 | 0.999997914989212 | DDO/ACVR2A | 2 | FALSE | FALSE |
| robust_up | BP | GO:0010566 | regulation of ketone biosynthetic process | 2/1235 | 18/10880 | 0.622410783051439 | 0.999997914989212 | 0.999997914989212 | CLCN2/SIRT5 | 2 | FALSE | FALSE |
| robust_up | BP | GO:0010954 | positive regulation of protein processing | 2/1235 | 18/10880 | 0.622410783051439 | 0.999997914989212 | 0.999997914989212 | HPN/ADAM8 | 2 | FALSE | FALSE |
| robust_up | BP | GO:0010968 | regulation of microtubule nucleation | 2/1235 | 18/10880 | 0.622410783051439 | 0.999997914989212 | 0.999997914989212 | PAK1/EML2 | 2 | FALSE | FALSE |
| robust_up | BP | GO:0019430 | removal of superoxide radicals | 2/1235 | 18/10880 | 0.622410783051439 | 0.999997914989212 | 0.999997914989212 | SOD1/SOD3 | 2 | FALSE | FALSE |
| robust_up | BP | GO:0032528 | microvillus organization | 2/1235 | 18/10880 | 0.622410783051439 | 0.999997914989212 | 0.999997914989212 | RAPGEF6/FSCN1 | 2 | FALSE | FALSE |
| robust_up | BP | GO:0032727 | positive regulation of interferon-alpha production | 2/1235 | 18/10880 | 0.622410783051439 | 0.999997914989212 | 0.999997914989212 | IRF7/IFIH1 | 2 | FALSE | FALSE |
| robust_up | BP | GO:0034698 | response to gonadotropin | 2/1235 | 18/10880 | 0.622410783051439 | 0.999997914989212 | 0.999997914989212 | INHBA/SRD5A1 | 2 | FALSE | FALSE |
| robust_up | BP | GO:0035278 | miRNA-mediated gene silencing by inhibition of translat | 2/1235 | 18/10880 | 0.622410783051439 | 0.999997914989212 | 0.999997914989212 | AGO4/AGO1 | 2 | FALSE | FALSE |
| robust_up | BP | GO:0035372 | protein localization to microtubule | 2/1235 | 18/10880 | 0.622410783051439 | 0.999997914989212 | 0.999997914989212 | MAPRE3/MID1 | 2 | FALSE | FALSE |
| robust_up | BP | GO:0046885 | regulation of hormone biosynthetic process | 2/1235 | 18/10880 | 0.622410783051439 | 0.999997914989212 | 0.999997914989212 | CLCN2/NR3C1 | 2 | FALSE | FALSE |
| robust_up | BP | GO:0050732 | negative regulation of peptidyl-tyrosine phosphorylation | 2/1235 | 18/10880 | 0.622410783051439 | 0.999997914989212 | 0.999997914989212 | PARP14/SRCIN1 | 2 | FALSE | FALSE |

| set | ONTOLOGY | ID | Description | GeneRatio | BgRatio | pvalue | p.adjust | qvalue | geneID | Count | contains_NPPA | contains_NPPB |
|---|---|---|---|---|---|---|---|---|---|---|---|---|
| robust_up | BP | GO:0050891 | multicellular organismal-level water homeostasis | 2/1235 | 18/10880 | 0.622410783051439 | 0.999997914989212 | 0.999997914989212 | PRKACB/EXT1 | 2 | FALSE | FALSE |
| robust_up | BP | GO:0051438 | regulation of ubiquitin-protein transferase activity | 2/1235 | 18/10880 | 0.622410783051439 | 0.999997914989212 | 0.999997914989212 | ARRDC3/MAD2L1 | 2 | FALSE | FALSE |
| robust_up | BP | GO:0071305 | cellular response to vitamin D | 2/1235 | 18/10880 | 0.622410783051439 | 0.999997914989212 | 0.999997914989212 | GDAP1/PENK | 2 | FALSE | FALSE |
| robust_up | BP | GO:0071450 | cellular response to oxygen radical | 2/1235 | 18/10880 | 0.622410783051439 | 0.999997914989212 | 0.999997914989212 | SOD1/SOD3 | 2 | FALSE | FALSE |
| robust_up | BP | GO:0071451 | cellular response to superoxide | 2/1235 | 18/10880 | 0.622410783051439 | 0.999997914989212 | 0.999997914989212 | SOD1/SOD3 | 2 | FALSE | FALSE |
| robust_up | BP | GO:1902254 | negative regulation of intrinsic apoptotic signaling path | 2/1235 | 18/10880 | 0.622410783051439 | 0.999997914989212 | 0.999997914989212 | ARMC10/CD74 | 2 | FALSE | FALSE |
| robust_up | BP | GO:1903319 | positive regulation of protein maturation | 2/1235 | 18/10880 | 0.622410783051439 | 0.999997914989212 | 0.999997914989212 | HPN/ADAM8 | 2 | FALSE | FALSE |
| robust_up | BP | GO:1905146 | lysosomal protein catabolic process | 2/1235 | 18/10880 | 0.622410783051439 | 0.999997914989212 | 0.999997914989212 | MFSD8/GGA3 | 2 | FALSE | FALSE |
| robust_up | BP | GO:2000353 | positive regulation of endothelial cell apoptotic process | 2/1235 | 18/10880 | 0.622410783051439 | 0.999997914989212 | 0.999997914989212 | ITGA4/F3 | 2 | FALSE | FALSE |
| robust_up | BP | GO:0006383 | transcription by RNA polymerase III | 6/1235 | 56/10880 | 0.622645152962818 | 0.999997914989212 | 0.999997914989212 | POLR2L/SNAPC3/IVNS1ABP/BRF2/INHBA/POLR2F | 6 | FALSE | FALSE |
| robust_up | BP | GO:0006998 | nuclear envelope organization | 6/1235 | 56/10880 | 0.622645152962818 | 0.999997914989212 | 0.999997914989212 | VRK1/TMEM170A/CDC25A/REEP4/NSFL1C/UBE2I | 6 | FALSE | FALSE |
| robust_up | BP | GO:0044380 | protein localization to cytoskeleton | 6/1235 | 56/10880 | 0.622645152962818 | 0.999997914989212 | 0.999997914989212 | BICD1/KIAA0753/MAPRE3/MID1/CEP192/NSFL1C | 6 | FALSE | FALSE |
| robust_up | BP | GO:0007369 | gastrulation | 15/1235 | 139/10880 | 0.622991901280542 | 0.999997914989212 | 0.999997914989212 | EXT1/APOA1/ITGA4/APLN/TENM4/COL7A1/DLD/SYF2/ | 15 | FALSE | FALSE |
| robust_up | BP | GO:0048638 | regulation of developmental growth | 24/1235 | 221/10880 | 0.623960999973361 | 0.999997914989212 | 0.999997914989212 | SEMA5A/RGS2/COLQ/BBS2/LIN7B/CACNA2D2/RGS4/PA | 24 | FALSE | FALSE |
| robust_up | BP | GO:0071482 | cellular response to light stimulus | 9/1235 | 84/10880 | 0.624620651186132 | 0.999997914989212 | 0.999997914989212 | BAX/MME/RHNO1/XPC/TP53INP1/CRY2/RBX1/BAK1/CA | 9 | FALSE | FALSE |
| robust_up | BP | GO:0030308 | negative regulation of cell growth | 14/1235 | 130/10880 | 0.624721988041685 | 0.999997914989212 | 0.999997914989212 | SEMA5A/RGS2/NPPA/MYL2/CCDC85B/DACT3/RGS4/PAK | 14 | TRUE | FALSE |
| robust_up | BP | GO:0046467 | membrane lipid biosynthetic process | 13/1235 | 121/10880 | 0.626731984390266 | 0.999997914989212 | 0.999997914989212 | DPM1/B4GALNT1/GAL3ST3/PGAP3/PIGB/ABCG2/B3GAL | 13 | FALSE | FALSE |
| robust_up | BP | GO:0044057 | regulation of system process | 42/1235 | 384/10880 | 0.62721069647948 | 0.999997914989212 | 0.999997914989212 | SCN2B/MYOCD/APOA1/RGS2/CAMK2B/NPPA/GRM1/IRX | 42 | TRUE | FALSE |
| robust_up | BP | GO:0019882 | antigen processing and presentation | 8/1235 | 75/10880 | 0.628668498061431 | 0.999997914989212 | 0.999997914989212 | EXT1/B2M/HLA-DMB/LGMN/HLA-B/NOD1/CD74/HLA-D | 8 | FALSE | FALSE |
| robust_up | BP | GO:0030510 | regulation of BMP signaling pathway | 8/1235 | 75/10880 | 0.628668498061431 | 0.999997914989212 | 0.999997914989212 | SORL1/SFRP4/FZD1/HTRA1/DAND5/PRMT1/UBE2D1/ZN | 8 | FALSE | FALSE |
| robust_up | BP | GO:0044344 | cellular response to fibroblast growth factor stimulus | 8/1235 | 75/10880 | 0.628668498061431 | 0.999997914989212 | 0.999997914989212 | EXT1/SMOC2/APLN/FGF1/FGFR3/IFT80/SNCA/FIBP | 8 | FALSE | FALSE |
| robust_up | BP | GO:0045786 | negative regulation of cell cycle | 30/1235 | 276/10880 | 0.629528460087706 | 0.999997914989212 | 0.999997914989212 | CCND1/BRSK1/TOM1L2/FBXO4/RPS27L/PRMT2/DACT1/ | 30 | FALSE | FALSE |
| robust_up | BP | GO:0002526 | acute inflammatory response | 5/1235 | 47/10880 | 0.629825967406798 | 0.999997914989212 | 0.999997914989212 | EXT1/SPN/ADAM8/RHBDD3/F3 | 5 | FALSE | FALSE |
| robust_up | BP | GO:0003407 | neural retina development | 5/1235 | 47/10880 | 0.629825967406798 | 0.999997914989212 | 0.999997914989212 | IRX5/BBS10/THY1/TTC8/PRDM1 | 5 | FALSE | FALSE |
| robust_up | BP | GO:0015800 | acidic amino acid transport | 5/1235 | 47/10880 | 0.629825967406798 | 0.999997914989212 | 0.999997914989212 | GRM1/SLC6A13/TTYH2/SNCA/SLC38A6 | 5 | FALSE | FALSE |
| robust_up | BP | GO:0046173 | polyol biosynthetic process | 5/1235 | 47/10880 | 0.629825967406798 | 0.999997914989212 | 0.999997914989212 | PCBD2/QDPR/CYP2R1/SCP2/SNCA | 5 | FALSE | FALSE |
| robust_up | BP | GO:0009112 | nucleobase metabolic process | 3/1235 | 28/10880 | 0.630828738389326 | 0.999997914989212 | 0.999997914989212 | HPRT1/TYMP/DHODH | 3 | FALSE | FALSE |
| robust_up | BP | GO:0010644 | cell communication by electrical coupling | 3/1235 | 28/10880 | 0.630828738389326 | 0.999997914989212 | 0.999997914989212 | IRX3/TBX5/ATP1A3 | 3 | FALSE | FALSE |
| robust_up | BP | GO:0043247 | telomere maintenance in response to DNA damage | 3/1235 | 28/10880 | 0.630828738389326 | 0.999997914989212 | 0.999997914989212 | RUVBL1/TFPT/INO80C | 3 | FALSE | FALSE |
| robust_up | BP | GO:0045048 | protein insertion into ER membrane | 3/1235 | 28/10880 | 0.630828738389326 | 0.999997914989212 | 0.999997914989212 | EMC2/WDR83OS/TRAM1L1 | 3 | FALSE | FALSE |
| robust_up | BP | GO:0046320 | regulation of fatty acid oxidation | 3/1235 | 28/10880 | 0.630828738389326 | 0.999997914989212 | 0.999997914989212 | TYSND1/FMO4/SIRT4 | 3 | FALSE | FALSE |
| robust_up | BP | GO:0070670 | response to interleukin-4 | 3/1235 | 28/10880 | 0.630828738389326 | 0.999997914989212 | 0.999997914989212 | TCF7/PARP14/PTPRC | 3 | FALSE | FALSE |
| robust_up | BP | GO:0090207 | regulation of triglyceride metabolic process | 3/1235 | 28/10880 | 0.630828738389326 | 0.999997914989212 | 0.999997914989212 | SORL1/LMF1/MBOAT7 | 3 | FALSE | FALSE |
| robust_up | BP | GO:2000378 | negative regulation of reactive oxygen species metabolic | 3/1235 | 28/10880 | 0.630828738389326 | 0.999997914989212 | 0.999997914989212 | MPV17L/NDUFC2/SIRT5 | 3 | FALSE | FALSE |
| robust_up | BP | GO:2000406 | positive regulation of T cell migration | 3/1235 | 28/10880 | 0.630828738389326 | 0.999997914989212 | 0.999997914989212 | SPN/ADAM8/ITGA4 | 3 | FALSE | FALSE |
| robust_up | BP | GO:0002443 | leukocyte mediated immunity | 24/1235 | 222/10880 | 0.633034882232293 | 0.999997914989212 | 0.999997914989212 | UNG/HPRT1/SPN/PARP3/INPP5D/PTPRC/C1QBP/B2M/C | 24 | FALSE | FALSE |
| robust_up | BP | GO:0002690 | positive regulation of leukocyte chemotaxis | 7/1235 | 66/10880 | 0.633730975698387 | 0.999997914989212 | 0.999997914989212 | IL34/C1QBP/MDK/VEGFC/PTN/LGMN/CD74 | 7 | FALSE | FALSE |
| robust_up | BP | GO:0006406 | mRNA export from nucleus | 7/1235 | 66/10880 | 0.633730975698387 | 0.999997914989212 | 0.999997914989212 | PABPN1/DDX39B/CHTOP/GLE1/RAE1/SEM1/DDX19A | 7 | FALSE | FALSE |
| robust_up | BP | GO:0008589 | regulation of smoothened signaling pathway | 7/1235 | 66/10880 | 0.633730975698387 | 0.999997914989212 | 0.999997914989212 | PRKACB/TTC23/HERC4/KCTD6/MKS1/GORAB/STK36 | 7 | FALSE | FALSE |
| robust_up | BP | GO:0140029 | exocytic process | 7/1235 | 66/10880 | 0.633730975698387 | 0.999997914989212 | 0.999997914989212 | BRSK1/SNPH/EFR3A/SYTL2/PPFIA3/SNCA/NAPB | 7 | FALSE | FALSE |
| robust_up | BP | GO:2000144 | positive regulation of DNA-templated transcription initia | 7/1235 | 66/10880 | 0.633730975698387 | 0.999997914989212 | 0.999997914989212 | MED11/MED18/PAXIP1/MED22/MED31/MED30/ZNHIT1 | 7 | FALSE | FALSE |
| robust_up | BP | GO:2001057 | reactive nitrogen species metabolic process | 7/1235 | 66/10880 | 0.633730975698387 | 0.999997914989212 | 0.999997914989212 | DYNLL1/CYB5B/NOS1/DDAH2/ESR1/CLU/ACVR2A | 7 | FALSE | FALSE |
| robust_up | BP | GO:1901137 | carbohydrate derivative biosynthetic process | 49/1235 | 448/10880 | 0.6338282734202 | 0.999997914989212 | 0.999997914989212 | EXT1/NPPA/DPM1/OST4/HPRT1/NDUFB8/DNPH1/EOGT | 49 | TRUE | FALSE |
| robust_up | BP | GO:0043500 | muscle adaptation | 10/1235 | 94/10880 | 0.635122505334972 | 0.999997914989212 | 0.999997914989212 | RGS2/CAMK2B/NPPA/TNNI1/GATM/APLN/RGS4/PAK1/ | 10 | TRUE | FALSE |
| robust_up | BP | GO:1903522 | regulation of blood circulation | 21/1235 | 195/10880 | 0.635878716843604 | 0.999997914989212 | 0.999997914989212 | SCN2B/RGS2/NPPA/IRX5/MYL2/TNNI3/ITGA4/SUMO1/N | 21 | TRUE | FALSE |
| robust_up | BP | GO:0050851 | antigen receptor-mediated signaling pathway | 14/1235 | 131/10880 | 0.636424677746744 | 0.999997914989212 | 0.999997914989212 | BAX/THY1/KLHL6/GBP1/INPP5D/FYB1/PTPRC/BTN2A1/ | 14 | FALSE | FALSE |
| robust_up | BP | GO:0030282 | bone mineralization | 9/1235 | 85/10880 | 0.639057518802009 | 0.999997914989212 | 0.999997914989212 | TUFT1/ISG15/ATRAID/ASPN/ACVR2A/PTN/FGFR3/MEF2C | 9 | FALSE | FALSE |
| robust_up | BP | GO:0032946 | positive regulation of mononuclear cell proliferation | 9/1235 | 85/10880 | 0.639057518802009 | 0.999997914989212 | 0.999997914989212 | TNFRSF4/SPN/PTPRC/CCDC88B/HLA-DMB/MEF2C/GPAN | 9 | FALSE | FALSE |
| robust_up | BP | GO:0001523 | retinoid metabolic process | 4/1235 | 38/10880 | 0.639881612005674 | 0.999997914989212 | 0.999997914989212 | PNPLA4/ADH5/CYP26B1/CYP4V2 | 4 | FALSE | FALSE |
| robust_up | BP | GO:0006749 | glutathione metabolic process | 4/1235 | 38/10880 | 0.639881612005674 | 0.999997914989212 | 0.999997914989212 | GSTT2B/SOD1/GSTM5/SNCA | 4 | FALSE | FALSE |
| robust_up | BP | GO:0007632 | visual behavior | 4/1235 | 38/10880 | 0.639881612005674 | 0.999997914989212 | 0.999997914989212 | NPHP1/ATXN1/IFT20/KIT | 4 | FALSE | FALSE |
| robust_up | BP | GO:0014888 | striated muscle adaptation | 4/1235 | 38/10880 | 0.639881612005674 | 0.999997914989212 | 0.999997914989212 | CAMK2B/NPPA/TNNI1/APLN | 4 | TRUE | FALSE |
| robust_up | BP | GO:0019233 | sensory perception of pain | 4/1235 | 38/10880 | 0.639881612005674 | 0.999997914989212 | 0.999997914989212 | GRM1/MME/PENK/ITGA2 | 4 | FALSE | FALSE |
| robust_up | BP | GO:0033173 | calcineurin-NFAT signaling cascade | 4/1235 | 38/10880 | 0.639881612005674 | 0.999997914989212 | 0.999997914989212 | HOMER2/CAMTA1/CIB1/CHERP | 4 | FALSE | FALSE |
| robust_up | BP | GO:0035196 | miRNA processing | 4/1235 | 38/10880 | 0.639881612005674 | 0.999997914989212 | 0.999997914989212 | TRUB1/AGO4/AGO1/SPOUT1 | 4 | FALSE | FALSE |
| robust_up | BP | GO:0046148 | pigment biosynthetic process | 4/1235 | 38/10880 | 0.639881612005674 | 0.999997914989212 | 0.999997914989212 | TYRP1/FECH/TMEM14C/FLVCR1 | 4 | FALSE | FALSE |
| robust_up | BP | GO:0051952 | regulation of amine transport | 4/1235 | 38/10880 | 0.639881612005674 | 0.999997914989212 | 0.999997914989212 | RGS2/RGS4/SLC43A2/SNCA | 4 | FALSE | FALSE |
| robust_up | BP | GO:0055010 | ventricular cardiac muscle tissue morphogenesis | 4/1235 | 38/10880 | 0.639881612005674 | 0.999997914989212 | 0.999997914989212 | MYL2/TNNI3/TNNI1/PTCD2 | 4 | FALSE | FALSE |
| robust_up | BP | GO:0071867 | response to monoamine | 4/1235 | 38/10880 | 0.639881612005674 | 0.999997914989212 | 0.999997914989212 | APLP1/GNA14/RGS4/SRD5A1 | 4 | FALSE | FALSE |
| robust_up | BP | GO:0141156 | cAMP/PKA signal transduction | 4/1235 | 38/10880 | 0.639881612005674 | 0.999997914989212 | 0.999997914989212 | PDE1C/PKIA/PRKAR2B/SESN2 | 4 | FALSE | FALSE |
| robust_up | BP | GO:1903214 | regulation of protein targeting to mitochondrion | 4/1235 | 38/10880 | 0.639881612005674 | 0.999997914989212 | 0.999997914989212 | UBL5/TOMM7/HPS4/PARL | 4 | FALSE | FALSE |
| robust_up | BP | GO:1904645 | response to amyloid-beta | 4/1235 | 38/10880 | 0.639881612005674 | 0.999997914989212 | 0.999997914989212 | APOA1/ITGA4/LGMN/ATP1A3 | 4 | FALSE | FALSE |

| set | ONTOLOGY | ID | Description | GeneRatio | BgRatio | pvalue | p.adjust | qvalue | geneID | Count | contains_NPPA | contains_NPPB |
|---|---|---|---|---|---|---|---|---|---|---|---|---|
| robust_up | BP | GO:1990776 | response to angiotensin | 4/1235 | 38/10880 | 0.639881612005674 | 0.999997914989212 | 0.999997914989212 | NPPA/CAMK2A/INHBA/SLC26A6 | 4 | TRUE | FALSE |
| robust_up | BP | GO:0051604 | protein maturation | 50/1235 | 458/10880 | 0.640202370641612 | 0.999997914989212 | 0.999997914989212 | ANP32E/TBCA/HSPB1/PRKACB/NPPA/DPM1/LMAN2L/T[illegible] | 50 | TRUE | FALSE |
| robust_up | BP | GO:0010972 | negative regulation of G2/M transition of mitotic cell cyc | 6/1235 | 57/10880 | 0.640209619056497 | 0.999997914989212 | 0.999997914989212 | BRSK1/IER3/SYF2/CDK5RAP3/INTS3/BABAM1 | 6 | FALSE | FALSE |
| robust_up | BP | GO:0048678 | response to axon injury | 6/1235 | 57/10880 | 0.640209619056497 | 0.999997914989212 | 0.999997914989212 | BAX/MORN4/SOD1/PTN/NREP/SARM1 | 6 | FALSE | FALSE |
| robust_up | BP | GO:0002456 | T cell mediated immunity | 8/1235 | 76/10880 | 0.643844641261692 | 0.999997914989212 | 0.999997914989212 | HPRT1/SPN/PTPRC/B2M/RSAD2/TRAF2/HLA-B/KLRD1 | 8 | FALSE | FALSE |
| robust_up | BP | GO:0034644 | cellular response to UV | 8/1235 | 76/10880 | 0.643844641261692 | 0.999997914989212 | 0.999997914989212 | BAX/MME/RHNO1/XPC/TP53INP1/RBX1/BAK1/CASP9 | 8 | FALSE | FALSE |
| robust_up | BP | GO:0046486 | glycerolipid metabolic process | 31/1235 | 287/10880 | 0.64505159857197 | 0.999997914989212 | 0.999997914989212 | GPCPD1/SORL1/APOA1/DPM1/BPNT1/EFR3A/SLC44A3/[illegible] | 31 | FALSE | FALSE |
| robust_up | BP | GO:0060326 | cell chemotaxis | 20/1235 | 187/10880 | 0.646782729177371 | 0.999997914989212 | 0.999997914989212 | JAM3/SEMA5A/HSPB1/JAML/IL34/CXCL9/ADAM8/PIP5 | 20 | FALSE | FALSE |
| robust_up | BP | GO:0046651 | lymphocyte proliferation | 19/1235 | 178/10880 | 0.648321849629828 | 0.999997914989212 | 0.999997914989212 | BAX/HPRT1/TNFRSF4/SPN/INPP5D/PTPRC/TSPAN32/P | 19 | FALSE | FALSE |
| robust_up | BP | GO:0010595 | positive regulation of endothelial cell migration | 10/1235 | 95/10880 | 0.648645855167236 | 0.999997914989212 | 0.999997914989212 | HDAC9/SEMA5A/HSPB1/SMOC2/PDCD6/FGF1/VEGFC/C[illegible] | 10 | FALSE | FALSE |
| robust_up | BP | GO:0080164 | regulation of nitric oxide metabolic process | 5/1235 | 48/10880 | 0.648762667199426 | 0.999997914989212 | 0.999997914989212 | DYNLL1/DDAH2/ESR1/CLU/ACVR2A | 5 | FALSE | FALSE |
| robust_up | BP | GO:1904356 | regulation of telomere maintenance via telomere length | 5/1235 | 48/10880 | 0.648762667199426 | 0.999997914989212 | 0.999997914989212 | PARP3/FBXO4/HNRNPD/SLX4/DCP2 | 5 | FALSE | FALSE |
| robust_up | BP | GO:0071621 | granulocyte chemotaxis | 7/1235 | 67/10880 | 0.649771118041424 | 0.999997914989212 | 0.999997914989212 | JAM3/JAML/IL34/CXCL9/C1QBP/MDK/CD74 | 7 | FALSE | FALSE |
| robust_up | BP | GO:2000106 | regulation of leukocyte apoptotic process | 7/1235 | 67/10880 | 0.649771118041424 | 0.999997914989212 | 0.999997914989212 | BAX/ADAM8/IRF7/MEF2C/BBC3/GPAM/CD74 | 7 | FALSE | FALSE |
| robust_up | BP | GO:2001251 | negative regulation of chromosome organization | 7/1235 | 67/10880 | 0.649771118041424 | 0.999997914989212 | 0.999997914989212 | PARP3/MAD2L1/SETMAR/NAA10/CCNB1/SLX4/DCP2 | 7 | FALSE | FALSE |
| robust_up | BP | GO:0001702 | gastrulation with mouth forming second | 2/1235 | 19/10880 | 0.652343483492671 | 0.999997914989212 | 0.999997914989212 | TENM4/ACVR2A | 2 | FALSE | FALSE |
| robust_up | BP | GO:0002828 | regulation of type 2 immune response | 2/1235 | 19/10880 | 0.652343483492671 | 0.999997914989212 | 0.999997914989212 | RSAD2/CD74 | 2 | FALSE | FALSE |
| robust_up | BP | GO:0006968 | cellular defense response | 2/1235 | 19/10880 | 0.652343483492671 | 0.999997914989212 | 0.999997914989212 | SPN/CXCL9 | 2 | FALSE | FALSE |
| robust_up | BP | GO:0007628 | adult walking behavior | 2/1235 | 19/10880 | 0.652343483492671 | 0.999997914989212 | 0.999997914989212 | RNF170/UCHL1 | 2 | FALSE | FALSE |
| robust_up | BP | GO:0009220 | pyrimidine ribonucleotide biosynthetic process | 2/1235 | 19/10880 | 0.652343483492671 | 0.999997914989212 | 0.999997914989212 | DHODH/NME5 | 2 | FALSE | FALSE |
| robust_up | BP | GO:0015740 | C4-dicarboxylate transport | 2/1235 | 19/10880 | 0.652343483492671 | 0.999997914989212 | 0.999997914989212 | GFAP/SLC25A11 | 2 | FALSE | FALSE |
| robust_up | BP | GO:0021772 | olfactory bulb development | 2/1235 | 19/10880 | 0.652343483492671 | 0.999997914989212 | 0.999997914989212 | EXT1/TTC8 | 2 | FALSE | FALSE |
| robust_up | BP | GO:0032011 | ARF protein signal transduction | 2/1235 | 19/10880 | 0.652343483492671 | 0.999997914989212 | 0.999997914989212 | CYTH4/CYTH2 | 2 | FALSE | FALSE |
| robust_up | BP | GO:0032012 | regulation of ARF protein signal transduction | 2/1235 | 19/10880 | 0.652343483492671 | 0.999997914989212 | 0.999997914989212 | CYTH4/CYTH2 | 2 | FALSE | FALSE |
| robust_up | BP | GO:0032211 | negative regulation of telomere maintenance via telome | 2/1235 | 19/10880 | 0.652343483492671 | 0.999997914989212 | 0.999997914989212 | PARP3/DCP2 | 2 | FALSE | FALSE |
| robust_up | BP | GO:0034312 | diol biosynthetic process | 2/1235 | 19/10880 | 0.652343483492671 | 0.999997914989212 | 0.999997914989212 | PCBD2/QDPR | 2 | FALSE | FALSE |
| robust_up | BP | GO:0035336 | long-chain fatty-acyl-CoA metabolic process | 2/1235 | 19/10880 | 0.652343483492671 | 0.999997914989212 | 0.999997914989212 | HSD17B12/ACSL6 | 2 | FALSE | FALSE |
| robust_up | BP | GO:0038166 | angiotensin-activated signaling pathway | 2/1235 | 19/10880 | 0.652343483492671 | 0.999997914989212 | 0.999997914989212 | CAMK2A/SLC26A6 | 2 | FALSE | FALSE |
| robust_up | BP | GO:0042044 | fluid transport | 2/1235 | 19/10880 | 0.652343483492671 | 0.999997914989212 | 0.999997914989212 | EXT1/SLC26A6 | 2 | FALSE | FALSE |
| robust_up | BP | GO:0043153 | entrainment of circadian clock by photoperiod | 2/1235 | 19/10880 | 0.652343483492671 | 0.999997914989212 | 0.999997914989212 | CRY2/MTA1 | 2 | FALSE | FALSE |
| robust_up | BP | GO:0043373 | CD4-positive, alpha-beta T cell lineage commitment | 2/1235 | 19/10880 | 0.652343483492671 | 0.999997914989212 | 0.999997914989212 | SPN/LGALS1 | 2 | FALSE | FALSE |
| robust_up | BP | GO:0046033 | AMP metabolic process | 2/1235 | 19/10880 | 0.652343483492671 | 0.999997914989212 | 0.999997914989212 | HPRT1/NT5E | 2 | FALSE | FALSE |
| robust_up | BP | GO:0046599 | regulation of centriole replication | 2/1235 | 19/10880 | 0.652343483492671 | 0.999997914989212 | 0.999997914989212 | PLK2/PPP1R35 | 2 | FALSE | FALSE |
| robust_up | BP | GO:0046931 | pore complex assembly | 2/1235 | 19/10880 | 0.652343483492671 | 0.999997914989212 | 0.999997914989212 | TMEM170A/PLEKHA7 | 2 | FALSE | FALSE |
| robust_up | BP | GO:0060907 | positive regulation of macrophage cytokine production | 2/1235 | 19/10880 | 0.652343483492671 | 0.999997914989212 | 0.999997914989212 | NOD1/CD74 | 2 | FALSE | FALSE |
| robust_up | BP | GO:0090630 | activation of GTPase activity | 2/1235 | 19/10880 | 0.652343483492671 | 0.999997914989212 | 0.999997914989212 | CCDC125/PIP5K1A | 2 | FALSE | FALSE |
| robust_up | BP | GO:0090670 | RNA localization to Cajal body | 2/1235 | 19/10880 | 0.652343483492671 | 0.999997914989212 | 0.999997914989212 | RUVBL1/DCP2 | 2 | FALSE | FALSE |
| robust_up | BP | GO:0090671 | telomerase RNA localization to Cajal body | 2/1235 | 19/10880 | 0.652343483492671 | 0.999997914989212 | 0.999997914989212 | RUVBL1/DCP2 | 2 | FALSE | FALSE |
| robust_up | BP | GO:0090672 | telomerase RNA localization | 2/1235 | 19/10880 | 0.652343483492671 | 0.999997914989212 | 0.999997914989212 | RUVBL1/DCP2 | 2 | FALSE | FALSE |
| robust_up | BP | GO:0090685 | RNA localization to nucleus | 2/1235 | 19/10880 | 0.652343483492671 | 0.999997914989212 | 0.999997914989212 | RUVBL1/DCP2 | 2 | FALSE | FALSE |
| robust_up | BP | GO:1900078 | positive regulation of cellular response to insulin stimulu | 2/1235 | 19/10880 | 0.652343483492671 | 0.999997914989212 | 0.999997914989212 | SORL1/PAK1 | 2 | FALSE | FALSE |
| robust_up | BP | GO:1901526 | positive regulation of mitophagy | 2/1235 | 19/10880 | 0.652343483492671 | 0.999997914989212 | 0.999997914989212 | OMA1/TOMM7 | 2 | FALSE | FALSE |
| robust_up | BP | GO:1904893 | negative regulation of receptor signaling pathway via ST | 2/1235 | 19/10880 | 0.652343483492671 | 0.999997914989212 | 0.999997914989212 | PARP14/PTPRC | 2 | FALSE | FALSE |
| robust_up | BP | GO:2000434 | regulation of protein neddylation | 2/1235 | 19/10880 | 0.652343483492671 | 0.999997914989212 | 0.999997914989212 | COPS7B/COPS4 | 2 | FALSE | FALSE |
| robust_up | BP | GO:0032231 | regulation of actin filament bundle assembly | 9/1235 | 86/10880 | 0.653184360627995 | 0.999997914989212 | 0.999997914989212 | APOA1/FHOD3/TTC8/EVL/PAK1/STMN1/PHLDB2/CGNL1 | 9 | FALSE | FALSE |
| robust_up | BP | GO:0051209 | release of sequestered calcium ion into cytosol | 9/1235 | 86/10880 | 0.653184360627995 | 0.999997914989212 | 0.999997914989212 | BAX/THY1/CXCL9/PTPRC/GHITM/NOL3/PLCB2/CHERP/S | 9 | FALSE | FALSE |
| robust_up | BP | GO:0000132 | establishment of mitotic spindle orientation | 3/1235 | 29/10880 | 0.654962801497359 | 0.999997914989212 | 0.999997914989212 | MAD2L1/HDAC3/NSFL1C | 3 | FALSE | FALSE |
| robust_up | BP | GO:0000289 | nuclear-transcribed mRNA poly(A) tail shortening | 3/1235 | 29/10880 | 0.654962801497359 | 0.999997914989212 | 0.999997914989212 | CNOT3/POLR2G/CPEB3 | 3 | FALSE | FALSE |
| robust_up | BP | GO:0030279 | negative regulation of ossification | 3/1235 | 29/10880 | 0.654962801497359 | 0.999997914989212 | 0.999997914989212 | MDK/ACVR2A/MEF2C | 3 | FALSE | FALSE |
| robust_up | BP | GO:0032366 | intracellular sterol transport | 3/1235 | 29/10880 | 0.654962801497359 | 0.999997914989212 | 0.999997914989212 | VPS52/ARV1/SCP2 | 3 | FALSE | FALSE |
| robust_up | BP | GO:0034381 | plasma lipoprotein particle clearance | 3/1235 | 29/10880 | 0.654962801497359 | 0.999997914989212 | 0.999997914989212 | APOA1/CNPY2/LMF1 | 3 | FALSE | FALSE |
| robust_up | BP | GO:0043903 | regulation of biological process involved in symbiotic int | 3/1235 | 29/10880 | 0.654962801497359 | 0.999997914989212 | 0.999997914989212 | POMC/CD74/LGALS1 | 3 | FALSE | FALSE |
| robust_up | BP | GO:0045429 | positive regulation of nitric oxide biosynthetic process | 3/1235 | 29/10880 | 0.654962801497359 | 0.999997914989212 | 0.999997914989212 | DDAH2/ESR1/CLU | 3 | FALSE | FALSE |
| robust_up | BP | GO:0045879 | negative regulation of smoothened signaling pathway | 3/1235 | 29/10880 | 0.654962801497359 | 0.999997914989212 | 0.999997914989212 | PRKACB/HERC4/KCTD6 | 3 | FALSE | FALSE |
| robust_up | BP | GO:0051155 | positive regulation of striated muscle cell differentiation | 3/1235 | 29/10880 | 0.654962801497359 | 0.999997914989212 | 0.999997914989212 | MYOCD/MEF2C/CYP26B1 | 3 | FALSE | FALSE |
| robust_up | BP | GO:0051938 | L-glutamate import | 3/1235 | 29/10880 | 0.654962801497359 | 0.999997914989212 | 0.999997914989212 | GRM1/TTYH2/SLC38A6 | 3 | FALSE | FALSE |
| robust_up | BP | GO:0061081 | positive regulation of myeloid leukocyte cytokine produ | 3/1235 | 29/10880 | 0.654962801497359 | 0.999997914989212 | 0.999997914989212 | KIT/NOD1/CD74 | 3 | FALSE | FALSE |
| robust_up | BP | GO:1903955 | positive regulation of protein targeting to mitochondrio | 3/1235 | 29/10880 | 0.654962801497359 | 0.999997914989212 | 0.999997914989212 | UBL5/TOMM7/HPS4 | 3 | FALSE | FALSE |
| robust_up | BP | GO:0045666 | positive regulation of neuron differentiation | 6/1235 | 58/10880 | 0.657276671414824 | 0.999997914989212 | 0.999997914989212 | IMPACT/IRX3/NAP1L2/MEF2C/ARHGEF2/TCF3 | 6 | FALSE | FALSE |
| robust_up | BP | GO:1902750 | negative regulation of cell cycle G2/M phase transition | 6/1235 | 58/10880 | 0.657276671414824 | 0.999997914989212 | 0.999997914989212 | BRSK1/IER3/SYF2/CDK5RAP3/INTS3/BABAM1 | 6 | FALSE | FALSE |
| robust_up | BP | GO:0050728 | negative regulation of inflammatory response | 11/1235 | 105/10880 | 0.657573393110972 | 0.999997914989212 | 0.999997914989212 | NLRX1/APOA1/SPN/PSMB4/PRMT2/PTPRC/MDK/SOD1/ | 11 | FALSE | FALSE |
| robust_up | BP | GO:0032259 | methylation | 19/1235 | 179/10880 | 0.658129198591545 | 0.999997914989212 | 0.999997914989212 | PRDM1/DPH5/PRMT2/METTL21EP/SMYD5/METTL18/GT | 19 | FALSE | FALSE |

| set | ONTOLOGY | ID | Description | GeneRatio | BgRatio | pvalue | p.adjust | qvalue | geneID | Count | contains_NPPA | contains_NPPB |
|---|---|---|---|---|---|---|---|---|---|---|---|---|
| robust_up | BP | GO:0071229 | cellular response to acid chemical | 8/1235 | 77/10880 | 0.65866200115067 | 0.999997914989212 | 0.999997914989212 | COL16A1/HNRNPD/SESN2/COL4A6/PRMT1/RBX1/CPEB | 8 | FALSE | FALSE |
| robust_up | BP | GO:1901890 | positive regulation of cell junction assembly | 8/1235 | 77/10880 | 0.65866200115067 | 0.999997914989212 | 0.999997914989212 | THY1/COL16A1/IL1RAP/NPHP1/IRX3/SLITRK6/TBX5/AGR | 8 | FALSE | FALSE |
| robust_up | BP | GO:0031099 | regeneration | 14/1235 | 133/10880 | 0.659263932237424 | 0.999997914989212 | 0.999997914989212 | PTGFRN/CCND1/THY1/GFAP/NR0B2/TMEM182/MDK/PT | 14 | FALSE | FALSE |
| robust_up | BP | GO:0032480 | negative regulation of type I interferon production | 4/1235 | 39/10880 | 0.660560792586775 | 0.999997914989212 | 0.999997914989212 | NLRX1/XAF1/RBX1/DHX58 | 4 | FALSE | FALSE |
| robust_up | BP | GO:0032623 | interleukin-2 production | 4/1235 | 39/10880 | 0.660560792586775 | 0.999997914989212 | 0.999997914989212 | GBP1/HOMER2/PTPRC/TRAF2 | 4 | FALSE | FALSE |
| robust_up | BP | GO:0032663 | regulation of interleukin-2 production | 4/1235 | 39/10880 | 0.660560792586775 | 0.999997914989212 | 0.999997914989212 | GBP1/HOMER2/PTPRC/TRAF2 | 4 | FALSE | FALSE |
| robust_up | BP | GO:0043001 | Golgi to plasma membrane protein transport | 4/1235 | 39/10880 | 0.660560792586775 | 0.999997914989212 | 0.999997914989212 | KIF13A/BBS2/LYPLAL1/GGA3 | 4 | FALSE | FALSE |
| robust_up | BP | GO:0045058 | T cell selection | 4/1235 | 39/10880 | 0.660560792586775 | 0.999997914989212 | 0.999997914989212 | SPN/PTPRC/CD74/LGALS1 | 4 | FALSE | FALSE |
| robust_up | BP | GO:0060038 | cardiac muscle cell proliferation | 4/1235 | 39/10880 | 0.660560792586775 | 0.999997914989212 | 0.999997914989212 | TENM4/MEF2C/TBX5/CCNB1 | 4 | FALSE | FALSE |
| robust_up | BP | GO:0071902 | positive regulation of protein serine/threonine kinase ac | 4/1235 | 39/10880 | 0.660560792586775 | 0.999997914989212 | 0.999997914989212 | FGF1/PSMD10/TRAF2/CIB1 | 4 | FALSE | FALSE |
| robust_up | BP | GO:0051302 | regulation of cell division | 13/1235 | 124/10880 | 0.662378380770916 | 0.999997914989212 | 0.999997914989212 | KIF13A/KLHL13/SMYD5/CETN2/MDK/FGF1/VEGFC/MBIP | 13 | FALSE | FALSE |
| robust_up | BP | GO:0031644 | regulation of nervous system process | 7/1235 | 68/10880 | 0.665388171606254 | 0.999997914989212 | 0.999997914989212 | GRM1/TYMP/TENM4/ITGAX/RGS4/TMEM25/ITGA2 | 7 | FALSE | FALSE |
| robust_up | BP | GO:0055117 | regulation of cardiac muscle contraction | 7/1235 | 68/10880 | 0.665388171606254 | 0.999997914989212 | 0.999997914989212 | RGS2/NPPA/TNNI3/SUMO1/NOS1/TNNI3K/BIN1 | 7 | TRUE | FALSE |
| robust_up | BP | GO:0090277 | positive regulation of peptide hormone secretion | 7/1235 | 68/10880 | 0.665388171606254 | 0.999997914989212 | 0.999997914989212 | VSNL1/DYNLL1/NR0B2/APLN/GPR27/PSMD9/TM7SF3 | 7 | FALSE | FALSE |
| robust_up | BP | GO:0031214 | biomineral tissue development | 12/1235 | 115/10880 | 0.665943263811807 | 0.999997914989212 | 0.999997914989212 | TUFT1/ISG15/ATRAID/ASPN/ACVR2A/WLS/CNNM4/PTN/ | 12 | FALSE | FALSE |
| robust_up | BP | GO:0051283 | negative regulation of sequestering of calcium ion | 9/1235 | 87/10880 | 0.666990990549212 | 0.999997914989212 | 0.999997914989212 | BAX/THY1/CXCL9/PTPRC/GHITM/NOL3/PLCB2/CHERP/S | 9 | FALSE | FALSE |
| robust_up | BP | GO:0007405 | neuroblast proliferation | 5/1235 | 49/10880 | 0.667075094157476 | 0.999997914989212 | 0.999997914989212 | ACSL6/VEGFC/PTN/ARHGEF2/DOCK7 | 5 | FALSE | FALSE |
| robust_up | BP | GO:0042440 | pigment metabolic process | 5/1235 | 49/10880 | 0.667075094157476 | 0.999997914989212 | 0.999997914989212 | TYRP1/FECH/TMEM14C/FLVCR1/SLCO2B1 | 5 | FALSE | FALSE |
| robust_up | BP | GO:0045806 | negative regulation of endocytosis | 5/1235 | 49/10880 | 0.667075094157476 | 0.999997914989212 | 0.999997914989212 | SCAMP5/UNC119/B2M/ANKRD13D/UBQLN2 | 5 | FALSE | FALSE |
| robust_up | BP | GO:0050766 | positive regulation of phagocytosis | 5/1235 | 49/10880 | 0.667075094157476 | 0.999997914989212 | 0.999997914989212 | APOA1/PTPRC/LYAR/SOD1/ITGA2 | 5 | FALSE | FALSE |
| robust_up | BP | GO:0070918 | regulatory ncRNA processing | 5/1235 | 49/10880 | 0.667075094157476 | 0.999997914989212 | 0.999997914989212 | TRUB1/AGO4/AGO1/SPOUT1/MAEL | 5 | FALSE | FALSE |
| robust_up | BP | GO:0046034 | ATP metabolic process | 19/1235 | 180/10880 | 0.667793973740229 | 0.999997914989212 | 0.999997914989212 | NDUFB8/NDUFV3/NMNAT1/XPO4/PFKL/NDUFB5/GAPD | 19 | FALSE | FALSE |
| robust_up | BP | GO:0002753 | cytoplasmic pattern recognition receptor signaling path | 18/1235 | 171/10880 | 0.669952660961949 | 0.999997914989212 | 0.999997914989212 | NLRX1/PCBP2/LYPLAL1/ATAT1/RNF170/OAS3/OAS1/DDX | 18 | FALSE | FALSE |
| robust_up | BP | GO:0007548 | sex differentiation | 18/1235 | 171/10880 | 0.669952660961949 | 0.999997914989212 | 0.999997914989212 | BAX/IRX5/CCND1/GAS2/AGO4/WDR48/ESR1/SOD1/AC | 18 | FALSE | FALSE |
| robust_up | BP | GO:0045859 | regulation of protein kinase activity | 18/1235 | 171/10880 | 0.669952660961949 | 0.999997914989212 | 0.999997914989212 | UNC119/NPPA/THY1/PKIA/PTPRC/CDC25A/SRCIN1/GAD | 18 | TRUE | FALSE |
| robust_up | BP | GO:0001508 | action potential | 11/1235 | 106/10880 | 0.670054724440093 | 0.999997914989212 | 0.999997914989212 | SCN2B/BBS10/SUMO1/NOS1/GNA14/CLCN2/KCNA4/SO | 11 | FALSE | FALSE |
| robust_up | BP | GO:0006354 | DNA-templated transcription elongation | 14/1235 | 134/10880 | 0.670387852428973 | 0.999997914989212 | 0.999997914989212 | MED11/RECQL5/TCEA2/HMGN1/GTF2F2/INTS3/MED18/ | 14 | FALSE | FALSE |
| robust_up | BP | GO:0030326 | embryonic limb morphogenesis | 8/1235 | 78/10880 | 0.673109852870243 | 0.999997914989212 | 0.999997914989212 | BAX/TMEM231/MKS1/HAND2/FLVCR1/CYP26B1/TBX5/A | 8 | FALSE | FALSE |
| robust_up | BP | GO:0035113 | embryonic appendage morphogenesis | 8/1235 | 78/10880 | 0.673109852870243 | 0.999997914989212 | 0.999997914989212 | BAX/TMEM231/MKS1/HAND2/FLVCR1/CYP26B1/TBX5/A | 8 | FALSE | FALSE |
| robust_up | BP | GO:0015849 | organic acid transport | 21/1235 | 199/10880 | 0.673205337493777 | 0.999997914989212 | 0.999997914989212 | SFXN5/RGS2/GRM1/SLC16A9/GFAP/SLC6A13/SLC16A14/ | 21 | FALSE | FALSE |
| robust_up | BP | GO:0046942 | carboxylic acid transport | 21/1235 | 199/10880 | 0.673205337493777 | 0.999997914989212 | 0.999997914989212 | SFXN5/RGS2/GRM1/SLC16A9/GFAP/SLC6A13/SLC16A14/ | 21 | FALSE | FALSE |
| robust_up | BP | GO:0032024 | positive regulation of insulin secretion | 6/1235 | 59/10880 | 0.673832753068651 | 0.999997914989212 | 0.999997914989212 | VSNL1/DYNLL1/NR0B2/GPR27/PSMD9/TM7SF3 | 6 | FALSE | FALSE |
| robust_up | BP | GO:0032922 | circadian regulation of gene expression | 6/1235 | 59/10880 | 0.673832753068651 | 0.999997914989212 | 0.999997914989212 | NR0B2/MAGED1/HDAC3/CRY2/MTA1/BHLHE41 | 6 | FALSE | FALSE |
| robust_up | BP | GO:0034308 | primary alcohol metabolic process | 6/1235 | 59/10880 | 0.673832753068651 | 0.999997914989212 | 0.999997914989212 | CLCN2/NAPEPLD/PNPLA4/CYP11A1/PECR/CBR4 | 6 | FALSE | FALSE |
| robust_up | BP | GO:0035107 | appendage morphogenesis | 10/1235 | 97/10880 | 0.6748395080171 | 0.999997914989212 | 0.999997914989212 | BAX/EXT1/TMEM231/MKS1/HAND2/BAK1/FLVCR1/CYP2 | 10 | FALSE | FALSE |
| robust_up | BP | GO:0035108 | limb morphogenesis | 10/1235 | 97/10880 | 0.6748395080171 | 0.999997914989212 | 0.999997914989212 | BAX/EXT1/TMEM231/MKS1/HAND2/BAK1/FLVCR1/CYP2 | 10 | FALSE | FALSE |
| robust_up | BP | GO:0002694 | regulation of leukocyte activation | 39/1235 | 364/10880 | 0.676411734672189 | 0.999997914989212 | 0.999997914989212 | THY1/HMGB3/TNFRSF4/SPN/PARP3/TCF7/PRDM1/ADAM | 39 | FALSE | FALSE |
| robust_up | BP | GO:2001234 | negative regulation of apoptotic signaling pathway | 19/1235 | 181/10880 | 0.677312221664436 | 0.999997914989212 | 0.999997914989212 | BAX/HSPB1/UNC5B/GHITM/ARMC10/FZD1/IFI6/IVNS1 | 19 | FALSE | FALSE |
| robust_up | BP | GO:2001235 | positive regulation of apoptotic signaling pathway | 12/1235 | 116/10880 | 0.677761304790958 | 0.999997914989212 | 0.999997914989212 | BAX/MAGED1/CRADD/PTPRC/SOD1/CLU/ITM2C/INHBA/ | 12 | FALSE | FALSE |
| robust_up | BP | GO:0003161 | cardiac conduction system development | 3/1235 | 30/10880 | 0.677941468894626 | 0.999997914989212 | 0.999997914989212 | NPPA/IRX3/TBX5 | 3 | TRUE | FALSE |
| robust_up | BP | GO:0008038 | neuron recognition | 3/1235 | 30/10880 | 0.677941468894626 | 0.999997914989212 | 0.999997914989212 | SEMA5A/EXT1/PCDH12 | 3 | FALSE | FALSE |
| robust_up | BP | GO:0009620 | response to fungus | 3/1235 | 30/10880 | 0.677941468894626 | 0.999997914989212 | 0.999997914989212 | GAPDH/POMC/BAK1 | 3 | FALSE | FALSE |
| robust_up | BP | GO:0010559 | regulation of glycoprotein biosynthetic process | 3/1235 | 30/10880 | 0.677941468894626 | 0.999997914989212 | 0.999997914989212 | NECAB3/ITM2C/NECAB1 | 3 | FALSE | FALSE |
| robust_up | BP | GO:0019748 | secondary metabolic process | 3/1235 | 30/10880 | 0.677941468894626 | 0.999997914989212 | 0.999997914989212 | TYRP1/ARL1/CBR4 | 3 | FALSE | FALSE |
| robust_up | BP | GO:0042491 | inner ear auditory receptor cell differentiation | 3/1235 | 30/10880 | 0.677941468894626 | 0.999997914989212 | 0.999997914989212 | SOD1/SLITRK6/ELMOD3 | 3 | FALSE | FALSE |
| robust_up | BP | GO:0045103 | intermediate filament-based process | 3/1235 | 30/10880 | 0.677941468894626 | 0.999997914989212 | 0.999997914989212 | GFAP/SOD1/SYNC | 3 | FALSE | FALSE |
| robust_up | BP | GO:0045581 | negative regulation of T cell differentiation | 3/1235 | 30/10880 | 0.677941468894626 | 0.999997914989212 | 0.999997914989212 | MDK/CD74/LGALS1 | 3 | FALSE | FALSE |
| robust_up | BP | GO:0050805 | negative regulation of synaptic transmission | 3/1235 | 30/10880 | 0.677941468894626 | 0.999997914989212 | 0.999997914989212 | PENK/PLK2/PCDH17 | 3 | FALSE | FALSE |
| robust_up | BP | GO:0051654 | establishment of mitochondrion localization | 3/1235 | 30/10880 | 0.677941468894626 | 0.999997914989212 | 0.999997914989212 | TSPAN9/UCHL1/TRAK1 | 3 | FALSE | FALSE |
| robust_up | BP | GO:0070293 | renal absorption | 3/1235 | 30/10880 | 0.677941468894626 | 0.999997914989212 | 0.999997914989212 | MAGED2/RBX1/CLCNKB | 3 | FALSE | FALSE |
| robust_up | BP | GO:1904407 | positive regulation of nitric oxide metabolic process | 3/1235 | 30/10880 | 0.677941468894626 | 0.999997914989212 | 0.999997914989212 | DDAH2/ESR1/CLU | 3 | FALSE | FALSE |
| robust_up | BP | GO:0051336 | regulation of hydrolase activity | 15/1235 | 144/10880 | 0.677974768415016 | 0.999997914989212 | 0.999997914989212 | CCDC125/THY1/PIP5K1A/RAPGEF6/FGD1/GAPDH/STMN | 15 | FALSE | FALSE |
| robust_up | BP | GO:0002521 | leukocyte differentiation | 45/1235 | 419/10880 | 0.679465277892126 | 0.999997914989212 | 0.999997914989212 | HDAC9/BAX/IL34/HMGB3/SPN/STAT4/TCF7/RABL3/PRD | 45 | FALSE | FALSE |
| robust_up | BP | GO:0051650 | establishment of vesicle localization | 18/1235 | 172/10880 | 0.679678279549692 | 0.999997914989212 | 0.999997914989212 | KIF13A/CADPS/TRAPPC2/KLHL12/BBS2/LIN7B/AP3M2/B | 18 | FALSE | FALSE |
| robust_up | BP | GO:0002063 | chondrocyte development | 2/1235 | 20/10880 | 0.680352203567125 | 0.999997914989212 | 0.999997914989212 | EXT1/COL27A1 | 2 | FALSE | FALSE |
| robust_up | BP | GO:0002230 | positive regulation of defense response to virus by host | 2/1235 | 20/10880 | 0.680352203567125 | 0.999997914989212 | 0.999997914989212 | TRIM22/PARP9 | 2 | FALSE | FALSE |
| robust_up | BP | GO:0003401 | axis elongation | 2/1235 | 20/10880 | 0.680352203567125 | 0.999997914989212 | 0.999997914989212 | ESR1/FGF1 | 2 | FALSE | FALSE |
| robust_up | BP | GO:0006312 | mitotic recombination | 2/1235 | 20/10880 | 0.680352203567125 | 0.999997914989212 | 0.999997914989212 | RAD52/MSH2 | 2 | FALSE | FALSE |
| robust_up | BP | GO:0006766 | vitamin metabolic process | 2/1235 | 20/10880 | 0.680352203567125 | 0.999997914989212 | 0.999997914989212 | CYP2R1/CYP26B1 | 2 | FALSE | FALSE |
| robust_up | BP | GO:0006958 | complement activation, classical pathway | 2/1235 | 20/10880 | 0.680352203567125 | 0.999997914989212 | 0.999997914989212 | C1QBP/CLU | 2 | FALSE | FALSE |
| robust_up | BP | GO:0007039 | protein catabolic process in the vacuole | 2/1235 | 20/10880 | 0.680352203567125 | 0.999997914989212 | 0.999997914989212 | MFSD8/GGA3 | 2 | FALSE | FALSE |
| robust_up | BP | GO:0009648 | photoperiodism | 2/1235 | 20/10880 | 0.680352203567125 | 0.999997914989212 | 0.999997914989212 | CRY2/MTA1 | 2 | FALSE | FALSE |

| set | ONTOLOGY | ID | Description | GeneRatio | BgRatio | pvalue | p.adjust | qvalue | geneID | Count | contains_NPPA | contains_NPPB |
|---|---|---|---|---|---|---|---|---|---|---|---|---|
| robust_up | BP | GO:0010661 | positive regulation of muscle cell apoptotic process | 2/1235 | 20/10880 | 0.680352203567125 | 0.999997914989212 | 0.999997914989212 | RBM10/CAMK2A | 2 | FALSE | FALSE |
| robust_up | BP | GO:0016237 | microautophagy | 2/1235 | 20/10880 | 0.680352203567125 | 0.999997914989212 | 0.999997914989212 | ATG4C/ZNF418 | 2 | FALSE | FALSE |
| robust_up | BP | GO:0019369 | arachidonate metabolic process | 2/1235 | 20/10880 | 0.680352203567125 | 0.999997914989212 | 0.999997914989212 | MGST3/CTHRC1 | 2 | FALSE | FALSE |
| robust_up | BP | GO:0032401 | establishment of melanosome localization | 2/1235 | 20/10880 | 0.680352203567125 | 0.999997914989212 | 0.999997914989212 | BBS2/BLOC1S5 | 2 | FALSE | FALSE |
| robust_up | BP | GO:0032402 | melanosome transport | 2/1235 | 20/10880 | 0.680352203567125 | 0.999997914989212 | 0.999997914989212 | BBS2/BLOC1S5 | 2 | FALSE | FALSE |
| robust_up | BP | GO:0032689 | negative regulation of type II interferon production | 2/1235 | 20/10880 | 0.680352203567125 | 0.999997914989212 | 0.999997914989212 | C1QBP/INHBA | 2 | FALSE | FALSE |
| robust_up | BP | GO:0032958 | inositol phosphate biosynthetic process | 2/1235 | 20/10880 | 0.680352203567125 | 0.999997914989212 | 0.999997914989212 | SCP2/SNCA | 2 | FALSE | FALSE |
| robust_up | BP | GO:0036315 | cellular response to sterol | 2/1235 | 20/10880 | 0.680352203567125 | 0.999997914989212 | 0.999997914989212 | OSBPL7/INHBA | 2 | FALSE | FALSE |
| robust_up | BP | GO:0046339 | diacylglycerol metabolic process | 2/1235 | 20/10880 | 0.680352203567125 | 0.999997914989212 | 0.999997914989212 | DGKE/GPAM | 2 | FALSE | FALSE |
| robust_up | BP | GO:0048025 | negative regulation of mRNA splicing, via spliceosome | 2/1235 | 20/10880 | 0.680352203567125 | 0.999997914989212 | 0.999997914989212 | C1QBP/RBM10 | 2 | FALSE | FALSE |
| robust_up | BP | GO:0051131 | chaperone-mediated protein complex assembly | 2/1235 | 20/10880 | 0.680352203567125 | 0.999997914989212 | 0.999997914989212 | BBS10/CLU | 2 | FALSE | FALSE |
| robust_up | BP | GO:0055003 | cardiac myofibril assembly | 2/1235 | 20/10880 | 0.680352203567125 | 0.999997914989212 | 0.999997914989212 | FHOD3/MYL2 | 2 | FALSE | FALSE |
| robust_up | BP | GO:0060292 | long-term synaptic depression | 2/1235 | 20/10880 | 0.680352203567125 | 0.999997914989212 | 0.999997914989212 | PENK/PLK2 | 2 | FALSE | FALSE |
| robust_up | BP | GO:0060384 | innervation | 2/1235 | 20/10880 | 0.680352203567125 | 0.999997914989212 | 0.999997914989212 | ITGA4/SLITRK6 | 2 | FALSE | FALSE |
| robust_up | BP | GO:0061097 | regulation of protein tyrosine kinase activity | 2/1235 | 20/10880 | 0.680352203567125 | 0.999997914989212 | 0.999997914989212 | UNC119/SRCIN1 | 2 | FALSE | FALSE |
| robust_up | BP | GO:0070935 | 3'-UTR-mediated mRNA stabilization | 2/1235 | 20/10880 | 0.680352203567125 | 0.999997914989212 | 0.999997914989212 | RBM10/ANGEL2 | 2 | FALSE | FALSE |
| robust_up | BP | GO:1900117 | regulation of execution phase of apoptosis | 2/1235 | 20/10880 | 0.680352203567125 | 0.999997914989212 | 0.999997914989212 | CASP8/CASP9 | 2 | FALSE | FALSE |
| robust_up | BP | GO:1900151 | regulation of nuclear-transcribed mRNA catabolic proce | 2/1235 | 20/10880 | 0.680352203567125 | 0.999997914989212 | 0.999997914989212 | HNRNPD/CPEB3 | 2 | FALSE | FALSE |
| robust_up | BP | GO:1903672 | positive regulation of sprouting angiogenesis | 2/1235 | 20/10880 | 0.680352203567125 | 0.999997914989212 | 0.999997914989212 | S100A1/FGF1 | 2 | FALSE | FALSE |
| robust_up | BP | GO:1904036 | negative regulation of epithelial cell apoptotic process | 2/1235 | 20/10880 | 0.680352203567125 | 0.999997914989212 | 0.999997914989212 | MDK/HAND2 | 2 | FALSE | FALSE |
| robust_up | BP | GO:1905523 | positive regulation of macrophage migration | 2/1235 | 20/10880 | 0.680352203567125 | 0.999997914989212 | 0.999997914989212 | IL34/MDK | 2 | FALSE | FALSE |
| robust_up | BP | GO:2000178 | negative regulation of neural precursor cell proliferation | 2/1235 | 20/10880 | 0.680352203567125 | 0.999997914989212 | 0.999997914989212 | PTN/KDM2B | 2 | FALSE | FALSE |
| robust_up | BP | GO:2000738 | positive regulation of stem cell differentiation | 2/1235 | 20/10880 | 0.680352203567125 | 0.999997914989212 | 0.999997914989212 | PTN/TBX5 | 2 | FALSE | FALSE |
| robust_up | BP | GO:0006111 | regulation of gluconeogenesis | 4/1235 | 40/10880 | 0.68041943131934 | 0.999997914989212 | 0.999997914989212 | ACADM/SIRT7/SESN2/NR3C1 | 4 | FALSE | FALSE |
| robust_up | BP | GO:0050853 | B cell receptor signaling pathway | 4/1235 | 40/10880 | 0.68041943131934 | 0.999997914989212 | 0.999997914989212 | BAX/KLHL6/PTPRC/MEF2C | 4 | FALSE | FALSE |
| robust_up | BP | GO:0034502 | protein localization to chromosome | 9/1235 | 88/10880 | 0.68046861783893 | 0.999997914989212 | 0.999997914989212 | VRK1/PARP3/RPA1/IFFO1/ESR1/RHNO1/BOD1/MIS18A/ | 9 | FALSE | FALSE |
| robust_up | BP | GO:0051282 | regulation of sequestering of calcium ion | 9/1235 | 88/10880 | 0.68046861783893 | 0.999997914989212 | 0.999997914989212 | BAX/THY1/CXCL9/PTPRC/GHITM/NOL3/PLCB2/CHERP/S | 9 | FALSE | FALSE |
| robust_up | BP | GO:0090263 | positive regulation of canonical Wnt signaling pathway | 9/1235 | 88/10880 | 0.68046861783893 | 0.999997914989212 | 0.999997914989212 | SEMA5A/TMEM9/DACT1/SFRP4/NLE1/RUVBL1/WLS/FA[illegible] | 9 | FALSE | FALSE |
| robust_up | BP | GO:1901991 | negative regulation of mitotic cell cycle phase transition | 14/1235 | 135/10880 | 0.681307168581577 | 0.999997914989212 | 0.999997914989212 | CCND1/BRSK1/RPS27L/PRMT2/DACT1/MAD2L1/IER3/SY | 14 | FALSE | FALSE |
| robust_up | BP | GO:0045017 | glycerolipid biosynthetic process | 21/1235 | 200/10880 | 0.68221148621579 | 0.999997914989212 | 0.999997914989212 | APOA1/DPM1/BPNT1/EFR3A/SLC44A3/DGKE/INPP5D/P[illegible] | 21 | FALSE | FALSE |
| robust_up | BP | GO:0032103 | positive regulation of response to external stimulus | 50/1235 | 465/10880 | 0.683291907306792 | 0.999997914989212 | 0.999997914989212 | SEMA5A/NLRX1/HSPB1/PCBP2/IL34/GBP1/ADAM8/LYPL | 50 | FALSE | FALSE |
| robust_up | BP | GO:0006935 | chemotaxis | 30/1235 | 283/10880 | 0.684527298598396 | 0.999997914989212 | 0.999997914989212 | JAM3/SEMA5A/HSPB1/JAML/APOA1/IL34/SPN/CXCL9/ | 30 | FALSE | FALSE |
| robust_up | BP | GO:0042330 | taxis | 30/1235 | 283/10880 | 0.684527298598396 | 0.999997914989212 | 0.999997914989212 | JAM3/SEMA5A/HSPB1/JAML/APOA1/IL34/SPN/CXCL9/ | 30 | FALSE | FALSE |
| robust_up | BP | GO:0042475 | odontogenesis of dentin-containing tooth | 5/1235 | 50/10880 | 0.684750825237992 | 0.999997914989212 | 0.999997914989212 | BAX/ACVR2A/CNNM4/HAND2/ITGB6 | 5 | FALSE | FALSE |
| robust_up | BP | GO:0043536 | positive regulation of blood vessel endothelial cell migra | 5/1235 | 50/10880 | 0.684750825237992 | 0.999997914989212 | 0.999997914989212 | HDAC9/HSPB1/VEGFC/CIB1/PLK2 | 5 | FALSE | FALSE |
| robust_up | BP | GO:0046854 | phosphatidylinositol phosphate biosynthetic process | 5/1235 | 50/10880 | 0.684750825237992 | 0.999997914989212 | 0.999997914989212 | BPNT1/EFR3A/PIP5K1A/PIK3C2B/PIP4K2B | 5 | FALSE | FALSE |
| robust_up | BP | GO:0051898 | negative regulation of phosphatidylinositol 3-kinase/pro | 5/1235 | 50/10880 | 0.684750825237992 | 0.999997914989212 | 0.999997914989212 | PDCD6/SIRT7/WDR91/EPHA7/CIB1 | 5 | FALSE | FALSE |
| robust_up | BP | GO:0061333 | renal tubule morphogenesis | 5/1235 | 50/10880 | 0.684750825237992 | 0.999997914989212 | 0.999997914989212 | MAGED1/IRX3/FGF1/C1orf54/MEF2C | 5 | FALSE | FALSE |
| robust_up | BP | GO:0061371 | determination of heart left/right asymmetry | 5/1235 | 50/10880 | 0.684750825237992 | 0.999997914989212 | 0.999997914989212 | CCDC40/DAND5/HAND2/MEF2C/NPHP3 | 5 | FALSE | FALSE |
| robust_up | BP | GO:0086065 | cell communication involved in cardiac conduction | 5/1235 | 50/10880 | 0.684750825237992 | 0.999997914989212 | 0.999997914989212 | TNNI3K/IRX3/KCNJ3/TBX5/ATP1A3 | 5 | FALSE | FALSE |
| robust_up | BP | GO:1904063 | negative regulation of cation transmembrane transport | 5/1235 | 50/10880 | 0.684750825237992 | 0.999997914989212 | 0.999997914989212 | SUMO1/NOS1/RGS4/SLC30A1/BIN1 | 5 | FALSE | FALSE |
| robust_up | BP | GO:0006575 | modified amino acid metabolic process | 13/1235 | 126/10880 | 0.685066383615409 | 0.999997914989212 | 0.999997914989212 | ALDH4A1/HPN/GATM/ACADM/CRAT/DIO2/GSTT2B/SOD | 13 | FALSE | FALSE |
| robust_up | BP | GO:0007613 | memory | 8/1235 | 79/10880 | 0.687179206298224 | 0.999997914989212 | 0.999997914989212 | CHST10/ATXN1/MDK/CCND2/PTN/PLK2/LGMN/CPEB3 | 8 | FALSE | FALSE |
| robust_up | BP | GO:0045582 | positive regulation of T cell differentiation | 8/1235 | 79/10880 | 0.687179206298224 | 0.999997914989212 | 0.999997914989212 | ADAM8/PTPRC/MDK/SHB/SMARCE1/NKAP/BRD7/CD74 | 8 | FALSE | FALSE |
| robust_up | BP | GO:0061337 | cardiac conduction | 8/1235 | 79/10880 | 0.687179206298224 | 0.999997914989212 | 0.999997914989212 | SCN2B/TNNI3K/IRX3/KCNJ3/TBX5/ATP2A3/BIN1/ATP1A3 | 8 | FALSE | FALSE |
| robust_up | BP | GO:0071774 | response to fibroblast growth factor | 8/1235 | 79/10880 | 0.687179206298224 | 0.999997914989212 | 0.999997914989212 | EXT1/SMOC2/APLN/FGF1/FGFR3/IFT80/SNCA/FIBP | 8 | FALSE | FALSE |
| robust_up | BP | GO:0032784 | regulation of DNA-templated transcription elongation | 10/1235 | 98/10880 | 0.687494102293699 | 0.999997914989212 | 0.999997914989212 | MED11/RECQL5/TCEA2/HMGN1/INTS3/MED18/MED22/ | 10 | FALSE | FALSE |
| robust_up | BP | GO:0071214 | cellular response to abiotic stimulus | 27/1235 | 256/10880 | 0.688539176288618 | 0.999997914989212 | 0.999997914989212 | BAX/NPPA/GRM1/SWI5/MME/FBXO4/CRADD/TRPV3/CL | 27 | TRUE | FALSE |
| robust_up | BP | GO:0104004 | cellular response to environmental stimulus | 27/1235 | 256/10880 | 0.688539176288618 | 0.999997914989212 | 0.999997914989212 | BAX/NPPA/GRM1/SWI5/MME/FBXO4/CRADD/TRPV3/CL | 27 | TRUE | FALSE |
| robust_up | BP | GO:0002252 | immune effector process | 40/1235 | 375/10880 | 0.689018187990599 | 0.999997914989212 | 0.999997914989212 | NLRX1/APOA1/UNG/HPRT1/TNFRSF4/SPN/STAT4/PARP3 | 40 | FALSE | FALSE |
| robust_up | BP | GO:0098739 | import across plasma membrane | 12/1235 | 117/10880 | 0.689333996622567 | 0.999997914989212 | 0.999997914989212 | RGS2/GRM1/GFAP/SLC6A13/TRPV3/SLC9A5/RGS4/SLC4[illegible] | 12 | FALSE | FALSE |
| robust_up | BP | GO:0006360 | transcription by RNA polymerase I | 6/1235 | 60/10880 | 0.689867332912007 | 0.999997914989212 | 0.999997914989212 | POLR2L/SIRT7/LYAR/ACTR6/GTF2H5/POLR2F | 6 | FALSE | FALSE |
| robust_up | BP | GO:0035195 | miRNA-mediated post-transcriptional gene silencing | 6/1235 | 60/10880 | 0.689867332912007 | 0.999997914989212 | 0.999997914989212 | TRUB1/AGO4/MIR34AHG/AGO1/RBX1/MAEL | 6 | FALSE | FALSE |
| robust_up | BP | GO:0042472 | inner ear morphogenesis | 6/1235 | 60/10880 | 0.689867332912007 | 0.999997914989212 | 0.999997914989212 | HPN/BLOC1S5/SOD1/FZD2/SLITRK6/CTHRC1 | 6 | FALSE | FALSE |
| robust_up | BP | GO:0099565 | chemical synaptic transmission, postsynaptic | 6/1235 | 60/10880 | 0.689867332912007 | 0.999997914989212 | 0.999997914989212 | P2RX6/ATXN1/RGS4/MEF2C/SNCA/TMEM25 | 6 | FALSE | FALSE |
| robust_up | BP | GO:0050867 | positive regulation of cell activation | 26/1235 | 247/10880 | 0.690079682248272 | 0.999997914989212 | 0.999997914989212 | THY1/TNFRSF4/SPN/ADAM8/INPP5D/PTPRC/MDK/B2M/ | 26 | FALSE | FALSE |
| robust_up | BP | GO:0006644 | phospholipid metabolic process | 31/1235 | 293/10880 | 0.690762339278639 | 0.999997914989212 | 0.999997914989212 | GPCPD1/APOA1/DPM1/BPNT1/EFR3A/SLC44A3/DGKE/I[illegible] | 31 | FALSE | FALSE |
| robust_up | BP | GO:0016485 | protein processing | 17/1235 | 164/10880 | 0.692067382671584 | 0.999997914989212 | 0.999997914989212 | PRKACB/TYSND1/HPN/MME/ADAM8/SPCS1/F3/SIRT4/A | 17 | FALSE | FALSE |
| robust_up | BP | GO:0140013 | meiotic nuclear division | 9/1235 | 89/10880 | 0.693609803987816 | 0.999997914989212 | 0.999997914989212 | SKA2/MYBL1/AGO4/SIRT7/RAB24/MAEL/MCMDC2/CYP2 | 9 | FALSE | FALSE |
| robust_up | BP | GO:0030001 | metal ion transport | 52/1235 | 485/10880 | 0.694129890360356 | 0.999997914989212 | 0.999997914989212 | SCN2B/BAX/CAMK2B/NPPA/THY1/ORAI3/CXCL9/EPB41 | 52 | TRUE | FALSE |
| robust_up | BP | GO:0031960 | response to corticosteroid | 11/1235 | 108/10880 | 0.694214674563682 | 0.999997914989212 | 0.999997914989212 | CCND1/FECH/PTPRC/MDK/HDAC3/PTGDS/INHBA/NR3C1 | 11 | FALSE | FALSE |
| robust_up | BP | GO:0046822 | regulation of nucleocytoplasmic transport | 11/1235 | 108/10880 | 0.694214674563682 | 0.999997914989212 | 0.999997914989212 | MDFIC/XPO4/PKIA/SUMO1/SIRT7/MX2/RBM10/HDAC3/ | 11 | FALSE | FALSE |

| set | ONTOLOGY | ID | Description | GeneRatio | BgRatio | pvalue | p.adjust | qvalue | geneID | Count | contains_NPPA | contains_NPPB |
|---|---|---|---|---|---|---|---|---|---|---|---|---|
| robust_up | BP | GO:0051250 | negative regulation of lymphocyte activation | 11/1235 | 108/10880 | 0.694214674563682 | 0.999997914989212 | 0.999997914989212 | HMGB3/SPN/PARP3/INPP5D/RHBDD3/TSPAN32/MDK/G | 11 | FALSE | FALSE |
| robust_up | BP | GO:0002793 | positive regulation of peptide secretion | 7/1235 | 70/10880 | 0.695311282037729 | 0.999997914989212 | 0.999997914989212 | VSNL1/DYNLL1/NR0B2/APLN/GPR27/PSMD9/TM7SF3 | 7 | FALSE | FALSE |
| robust_up | BP | GO:0006626 | protein targeting to mitochondrion | 7/1235 | 70/10880 | 0.695311282037729 | 0.999997914989212 | 0.999997914989212 | GDAP1/UBL5/SIRT4/PIN1/TOMM7/HPS4/PARL | 7 | FALSE | FALSE |
| robust_up | BP | GO:0009141 | nucleoside triphosphate metabolic process | 23/1235 | 220/10880 | 0.695456696020415 | 0.999997914989212 | 0.999997914989212 | NDUFB8/CMPK2/NDUFV3/NMNAT1/XPO4/PFKL/NDUFB | 23 | FALSE | FALSE |
| robust_up | BP | GO:0006356 | regulation of transcription by RNA polymerase I | 4/1235 | 41/10880 | 0.699450214163783 | 0.999997914989212 | 0.999997914989212 | POLR2L/SIRT7/LYAR/ACTR6 | 4 | FALSE | FALSE |
| robust_up | BP | GO:0046503 | glycerolipid catabolic process | 4/1235 | 41/10880 | 0.699450214163783 | 0.999997914989212 | 0.999997914989212 | GPCPD1/SORL1/PNPLA4/ENPP2 | 4 | FALSE | FALSE |
| robust_up | BP | GO:0051293 | establishment of spindle localization | 4/1235 | 41/10880 | 0.699450214163783 | 0.999997914989212 | 0.999997914989212 | SKA2/MAD2L1/HDAC3/NSFL1C | 4 | FALSE | FALSE |
| robust_up | BP | GO:0006693 | prostaglandin metabolic process | 3/1235 | 31/10880 | 0.699765908298205 | 0.999997914989212 | 0.999997914989212 | PTGDS/CTHRC1/CD74 | 3 | FALSE | FALSE |
| robust_up | BP | GO:0010712 | regulation of collagen metabolic process | 3/1235 | 31/10880 | 0.699765908298205 | 0.999997914989212 | 0.999997914989212 | CBX8/INHBA/ITGA2 | 3 | FALSE | FALSE |
| robust_up | BP | GO:0022602 | ovulation cycle process | 3/1235 | 31/10880 | 0.699765908298205 | 0.999997914989212 | 0.999997914989212 | GAS2/ESR1/INHBA | 3 | FALSE | FALSE |
| robust_up | BP | GO:0048873 | homeostasis of number of cells within a tissue | 3/1235 | 31/10880 | 0.699765908298205 | 0.999997914989212 | 0.999997914989212 | BAX/RPA1/COL14A1 | 3 | FALSE | FALSE |
| robust_up | BP | GO:0050775 | positive regulation of dendrite morphogenesis | 3/1235 | 31/10880 | 0.699765908298205 | 0.999997914989212 | 0.999997914989212 | CAMK2B/MAPRE3/SLC30A1 | 3 | FALSE | FALSE |
| robust_up | BP | GO:0060306 | regulation of membrane repolarization | 3/1235 | 31/10880 | 0.699765908298205 | 0.999997914989212 | 0.999997914989212 | NPPA/NOS1/CACNB3 | 3 | TRUE | FALSE |
| robust_up | BP | GO:0071498 | cellular response to fluid shear stress | 3/1235 | 31/10880 | 0.699765908298205 | 0.999997914989212 | 0.999997914989212 | PRKACB/HDAC3/MEF2C | 3 | FALSE | FALSE |
| robust_up | BP | GO:0140448 | signaling receptor ligand precursor processing | 3/1235 | 31/10880 | 0.699765908298205 | 0.999997914989212 | 0.999997914989212 | MME/CASP1/DISP1 | 3 | FALSE | FALSE |
| robust_up | BP | GO:0150146 | cell junction disassembly | 3/1235 | 31/10880 | 0.699765908298205 | 0.999997914989212 | 0.999997914989212 | PLXNC1/KCNK13/SARM1 | 3 | FALSE | FALSE |
| robust_up | BP | GO:2000403 | positive regulation of lymphocyte migration | 3/1235 | 31/10880 | 0.699765908298205 | 0.999997914989212 | 0.999997914989212 | SPN/ADAM8/ITGA4 | 3 | FALSE | FALSE |
| robust_up | BP | GO:0000012 | single strand break repair | 1/1235 | 10/10880 | 0.700426618894716 | 0.999997914989212 | 0.999997914989212 | UNG | 1 | FALSE | FALSE |
| robust_up | BP | GO:0000491 | small nucleolar ribonucleoprotein complex assembly | 1/1235 | 10/10880 | 0.700426618894716 | 0.999997914989212 | 0.999997914989212 | RUVBL1 | 1 | FALSE | FALSE |
| robust_up | BP | GO:0000712 | resolution of meiotic recombination intermediates | 1/1235 | 10/10880 | 0.700426618894716 | 0.999997914989212 | 0.999997914989212 | SLX4 | 1 | FALSE | FALSE |
| robust_up | BP | GO:0002291 | T cell activation via T cell receptor contact with antige | 1/1235 | 10/10880 | 0.700426618894716 | 0.999997914989212 | 0.999997914989212 | HLA-DMB | 1 | FALSE | FALSE |
| robust_up | BP | GO:0002643 | regulation of tolerance induction | 1/1235 | 10/10880 | 0.700426618894716 | 0.999997914989212 | 0.999997914989212 | HLA-B | 1 | FALSE | FALSE |
| robust_up | BP | GO:0006004 | fucose metabolic process | 1/1235 | 10/10880 | 0.700426618894716 | 0.999997914989212 | 0.999997914989212 | HSD17B14 | 1 | FALSE | FALSE |
| robust_up | BP | GO:0006013 | mannose metabolic process | 1/1235 | 10/10880 | 0.700426618894716 | 0.999997914989212 | 0.999997914989212 | MPI | 1 | FALSE | FALSE |
| robust_up | BP | GO:0006048 | UDP-N-acetylglucosamine biosynthetic process | 1/1235 | 10/10880 | 0.700426618894716 | 0.999997914989212 | 0.999997914989212 | GNPDA1 | 1 | FALSE | FALSE |
| robust_up | BP | GO:0006188 | IMP biosynthetic process | 1/1235 | 10/10880 | 0.700426618894716 | 0.999997914989212 | 0.999997914989212 | HPRT1 | 1 | FALSE | FALSE |
| robust_up | BP | GO:0006222 | UMP biosynthetic process | 1/1235 | 10/10880 | 0.700426618894716 | 0.999997914989212 | 0.999997914989212 | DHODH | 1 | FALSE | FALSE |
| robust_up | BP | GO:0006241 | CTP biosynthetic process | 1/1235 | 10/10880 | 0.700426618894716 | 0.999997914989212 | 0.999997914989212 | NME5 | 1 | FALSE | FALSE |
| robust_up | BP | GO:0006784 | heme A biosynthetic process | 1/1235 | 10/10880 | 0.700426618894716 | 0.999997914989212 | 0.999997914989212 | FECH | 1 | FALSE | FALSE |
| robust_up | BP | GO:0007214 | gamma-aminobutyric acid signaling pathway | 1/1235 | 10/10880 | 0.700426618894716 | 0.999997914989212 | 0.999997914989212 | GABRE | 1 | FALSE | FALSE |
| robust_up | BP | GO:0007271 | synaptic transmission, cholinergic | 1/1235 | 10/10880 | 0.700426618894716 | 0.999997914989212 | 0.999997914989212 | COLQ | 1 | FALSE | FALSE |
| robust_up | BP | GO:0007406 | negative regulation of neuroblast proliferation | 1/1235 | 10/10880 | 0.700426618894716 | 0.999997914989212 | 0.999997914989212 | PTN | 1 | FALSE | FALSE |
| robust_up | BP | GO:0009143 | nucleoside triphosphate catabolic process | 1/1235 | 10/10880 | 0.700426618894716 | 0.999997914989212 | 0.999997914989212 | DCTPP1 | 1 | FALSE | FALSE |
| robust_up | BP | GO:0009155 | purine deoxyribonucleotide catabolic process | 1/1235 | 10/10880 | 0.700426618894716 | 0.999997914989212 | 0.999997914989212 | DNPH1 | 1 | FALSE | FALSE |
| robust_up | BP | GO:0010226 | response to lithium ion | 1/1235 | 10/10880 | 0.700426618894716 | 0.999997914989212 | 0.999997914989212 | ADCY7 | 1 | FALSE | FALSE |
| robust_up | BP | GO:0010561 | negative regulation of glycoprotein biosynthetic process | 1/1235 | 10/10880 | 0.700426618894716 | 0.999997914989212 | 0.999997914989212 | ITM2C | 1 | FALSE | FALSE |
| robust_up | BP | GO:0010663 | positive regulation of striated muscle cell apoptotic proc | 1/1235 | 10/10880 | 0.700426618894716 | 0.999997914989212 | 0.999997914989212 | CAMK2A | 1 | FALSE | FALSE |
| robust_up | BP | GO:0010666 | positive regulation of cardiac muscle cell apoptotic proc | 1/1235 | 10/10880 | 0.700426618894716 | 0.999997914989212 | 0.999997914989212 | CAMK2A | 1 | FALSE | FALSE |
| robust_up | BP | GO:0014048 | regulation of glutamate secretion | 1/1235 | 10/10880 | 0.700426618894716 | 0.999997914989212 | 0.999997914989212 | SNCA | 1 | FALSE | FALSE |
| robust_up | BP | GO:0014059 | regulation of dopamine secretion | 1/1235 | 10/10880 | 0.700426618894716 | 0.999997914989212 | 0.999997914989212 | SNCA | 1 | FALSE | FALSE |
| robust_up | BP | GO:0015803 | branched-chain amino acid transport | 1/1235 | 10/10880 | 0.700426618894716 | 0.999997914989212 | 0.999997914989212 | SLC43A2 | 1 | FALSE | FALSE |
| robust_up | BP | GO:0015812 | gamma-aminobutyric acid transport | 1/1235 | 10/10880 | 0.700426618894716 | 0.999997914989212 | 0.999997914989212 | SLC6A13 | 1 | FALSE | FALSE |
| robust_up | BP | GO:0015937 | coenzyme A biosynthetic process | 1/1235 | 10/10880 | 0.700426618894716 | 0.999997914989212 | 0.999997914989212 | PPCS | 1 | FALSE | FALSE |
| robust_up | BP | GO:0017062 | respiratory chain complex III assembly | 1/1235 | 10/10880 | 0.700426618894716 | 0.999997914989212 | 0.999997914989212 | UQCC2 | 1 | FALSE | FALSE |
| robust_up | BP | GO:0018342 | protein prenylation | 1/1235 | 10/10880 | 0.700426618894716 | 0.999997914989212 | 0.999997914989212 | FNTB | 1 | FALSE | FALSE |
| robust_up | BP | GO:0019065 | receptor-mediated endocytosis of virus by host cell | 1/1235 | 10/10880 | 0.700426618894716 | 0.999997914989212 | 0.999997914989212 | KIAA0319L | 1 | FALSE | FALSE |
| robust_up | BP | GO:0021694 | cerebellar Purkinje cell layer formation | 1/1235 | 10/10880 | 0.700426618894716 | 0.999997914989212 | 0.999997914989212 | TTLL1 | 1 | FALSE | FALSE |
| robust_up | BP | GO:0021702 | cerebellar Purkinje cell differentiation | 1/1235 | 10/10880 | 0.700426618894716 | 0.999997914989212 | 0.999997914989212 | TTLL1 | 1 | FALSE | FALSE |
| robust_up | BP | GO:0021859 | pyramidal neuron differentiation | 1/1235 | 10/10880 | 0.700426618894716 | 0.999997914989212 | 0.999997914989212 | UQCRQ | 1 | FALSE | FALSE |
| robust_up | BP | GO:0030810 | positive regulation of nucleotide biosynthetic process | 1/1235 | 10/10880 | 0.700426618894716 | 0.999997914989212 | 0.999997914989212 | NDUFC2 | 1 | FALSE | FALSE |
| robust_up | BP | GO:0030836 | positive regulation of actin filament depolymerization | 1/1235 | 10/10880 | 0.700426618894716 | 0.999997914989212 | 0.999997914989212 | SEMA5A | 1 | FALSE | FALSE |
| robust_up | BP | GO:0030889 | negative regulation of B cell proliferation | 1/1235 | 10/10880 | 0.700426618894716 | 0.999997914989212 | 0.999997914989212 | INPP5D | 1 | FALSE | FALSE |
| robust_up | BP | GO:0030953 | astral microtubule organization | 1/1235 | 10/10880 | 0.700426618894716 | 0.999997914989212 | 0.999997914989212 | LIMK2 | 1 | FALSE | FALSE |
| robust_up | BP | GO:0031125 | rRNA 3'-end processing | 1/1235 | 10/10880 | 0.700426618894716 | 0.999997914989212 | 0.999997914989212 | REXO5 | 1 | FALSE | FALSE |
| robust_up | BP | GO:0031665 | negative regulation of lipopolysaccharide-mediated sign | 1/1235 | 10/10880 | 0.700426618894716 | 0.999997914989212 | 0.999997914989212 | CARD8 | 1 | FALSE | FALSE |
| robust_up | BP | GO:0031943 | regulation of glucocorticoid metabolic process | 1/1235 | 10/10880 | 0.700426618894716 | 0.999997914989212 | 0.999997914989212 | NR3C1 | 1 | FALSE | FALSE |
| robust_up | BP | GO:0032634 | interleukin-5 production | 1/1235 | 10/10880 | 0.700426618894716 | 0.999997914989212 | 0.999997914989212 | IL1RAP | 1 | FALSE | FALSE |
| robust_up | BP | GO:0032674 | regulation of interleukin-5 production | 1/1235 | 10/10880 | 0.700426618894716 | 0.999997914989212 | 0.999997914989212 | IL1RAP | 1 | FALSE | FALSE |
| robust_up | BP | GO:0032736 | positive regulation of interleukin-13 production | 1/1235 | 10/10880 | 0.700426618894716 | 0.999997914989212 | 0.999997914989212 | IL1RAP | 1 | FALSE | FALSE |
| robust_up | BP | GO:0032836 | glomerular basement membrane development | 1/1235 | 10/10880 | 0.700426618894716 | 0.999997914989212 | 0.999997914989212 | EXT1 | 1 | FALSE | FALSE |
| robust_up | BP | GO:0033189 | response to vitamin A | 1/1235 | 10/10880 | 0.700426618894716 | 0.999997914989212 | 0.999997914989212 | CYP26B1 | 1 | FALSE | FALSE |
| robust_up | BP | GO:0033572 | transferrin transport | 1/1235 | 10/10880 | 0.700426618894716 | 0.999997914989212 | 0.999997914989212 | B2M | 1 | FALSE | FALSE |

| set | ONTOLOGY | ID | Description | GeneRatio | BgRatio | pvalue | p.adjust | qvalue | geneID | Count | contains_NPPA | contains_NPPB |
|---|---|---|---|---|---|---|---|---|---|---|---|---|
| robust_up | BP | GO:0033690 | positive regulation of osteoblast proliferation | 1/1235 | 10/10880 | 0.700426618894716 | 0.999997914989212 | 0.999997914989212 | CTHRC1 | 1 | FALSE | FALSE |
| robust_up | BP | GO:0034392 | negative regulation of smooth muscle cell apoptotic pro | 1/1235 | 10/10880 | 0.700426618894716 | 0.999997914989212 | 0.999997914989212 | ESR1 | 1 | FALSE | FALSE |
| robust_up | BP | GO:0034393 | positive regulation of smooth muscle cell apoptotic proc | 1/1235 | 10/10880 | 0.700426618894716 | 0.999997914989212 | 0.999997914989212 | RBM10 | 1 | FALSE | FALSE |
| robust_up | BP | GO:0034551 | mitochondrial respiratory chain complex III assembly | 1/1235 | 10/10880 | 0.700426618894716 | 0.999997914989212 | 0.999997914989212 | UQCC2 | 1 | FALSE | FALSE |
| robust_up | BP | GO:0034638 | phosphatidylcholine catabolic process | 1/1235 | 10/10880 | 0.700426618894716 | 0.999997914989212 | 0.999997914989212 | ENPP2 | 1 | FALSE | FALSE |
| robust_up | BP | GO:0035655 | interleukin-18-mediated signaling pathway | 1/1235 | 10/10880 | 0.700426618894716 | 0.999997914989212 | 0.999997914989212 | CASP1 | 1 | FALSE | FALSE |
| robust_up | BP | GO:0036017 | response to erythropoietin | 1/1235 | 10/10880 | 0.700426618894716 | 0.999997914989212 | 0.999997914989212 | KIT | 1 | FALSE | FALSE |
| robust_up | BP | GO:0036462 | TRAIL-activated apoptotic signaling pathway | 1/1235 | 10/10880 | 0.700426618894716 | 0.999997914989212 | 0.999997914989212 | CASP8 | 1 | FALSE | FALSE |
| robust_up | BP | GO:0036490 | regulation of translation in response to endoplasmic reti | 1/1235 | 10/10880 | 0.700426618894716 | 0.999997914989212 | 0.999997914989212 | SESN2 | 1 | FALSE | FALSE |
| robust_up | BP | GO:0038092 | nodal signaling pathway | 1/1235 | 10/10880 | 0.700426618894716 | 0.999997914989212 | 0.999997914989212 | DAND5 | 1 | FALSE | FALSE |
| robust_up | BP | GO:0042415 | norepinephrine metabolic process | 1/1235 | 10/10880 | 0.700426618894716 | 0.999997914989212 | 0.999997914989212 | HAND2 | 1 | FALSE | FALSE |
| robust_up | BP | GO:0042749 | regulation of circadian sleep/wake cycle | 1/1235 | 10/10880 | 0.700426618894716 | 0.999997914989212 | 0.999997914989212 | PTGDS | 1 | FALSE | FALSE |
| robust_up | BP | GO:0043476 | pigment accumulation | 1/1235 | 10/10880 | 0.700426618894716 | 0.999997914989212 | 0.999997914989212 | BLOC1S5 | 1 | FALSE | FALSE |
| robust_up | BP | GO:0043482 | cellular pigment accumulation | 1/1235 | 10/10880 | 0.700426618894716 | 0.999997914989212 | 0.999997914989212 | BLOC1S5 | 1 | FALSE | FALSE |
| robust_up | BP | GO:0045019 | negative regulation of nitric oxide biosynthetic process | 1/1235 | 10/10880 | 0.700426618894716 | 0.999997914989212 | 0.999997914989212 | DYNLL1 | 1 | FALSE | FALSE |
| robust_up | BP | GO:0045136 | development of secondary sexual characteristics | 1/1235 | 10/10880 | 0.700426618894716 | 0.999997914989212 | 0.999997914989212 | BAX | 1 | FALSE | FALSE |
| robust_up | BP | GO:0045348 | positive regulation of MHC class II biosynthetic process | 1/1235 | 10/10880 | 0.700426618894716 | 0.999997914989212 | 0.999997914989212 | RFX5 | 1 | FALSE | FALSE |
| robust_up | BP | GO:0045779 | negative regulation of bone resorption | 1/1235 | 10/10880 | 0.700426618894716 | 0.999997914989212 | 0.999997914989212 | INPP5D | 1 | FALSE | FALSE |
| robust_up | BP | GO:0045842 | positive regulation of mitotic metaphase/anaphase trans | 1/1235 | 10/10880 | 0.700426618894716 | 0.999997914989212 | 0.999997914989212 | CDC23 | 1 | FALSE | FALSE |
| robust_up | BP | GO:0046160 | heme a metabolic process | 1/1235 | 10/10880 | 0.700426618894716 | 0.999997914989212 | 0.999997914989212 | FECH | 1 | FALSE | FALSE |
| robust_up | BP | GO:0046185 | aldehyde catabolic process | 1/1235 | 10/10880 | 0.700426618894716 | 0.999997914989212 | 0.999997914989212 | ADH5 | 1 | FALSE | FALSE |
| robust_up | BP | GO:0046501 | protoporphyrinogen IX metabolic process | 1/1235 | 10/10880 | 0.700426618894716 | 0.999997914989212 | 0.999997914989212 | FECH | 1 | FALSE | FALSE |
| robust_up | BP | GO:0046618 | xenobiotic export from cell | 1/1235 | 10/10880 | 0.700426618894716 | 0.999997914989212 | 0.999997914989212 | OSCP1 | 1 | FALSE | FALSE |
| robust_up | BP | GO:0048172 | regulation of short-term neuronal synaptic plasticity | 1/1235 | 10/10880 | 0.700426618894716 | 0.999997914989212 | 0.999997914989212 | PPFIA3 | 1 | FALSE | FALSE |
| robust_up | BP | GO:0048388 | endosomal lumen acidification | 1/1235 | 10/10880 | 0.700426618894716 | 0.999997914989212 | 0.999997914989212 | TMEM9 | 1 | FALSE | FALSE |
| robust_up | BP | GO:0050909 | sensory perception of taste | 1/1235 | 10/10880 | 0.700426618894716 | 0.999997914989212 | 0.999997914989212 | PLCB2 | 1 | FALSE | FALSE |
| robust_up | BP | GO:0051292 | nuclear pore complex assembly | 1/1235 | 10/10880 | 0.700426618894716 | 0.999997914989212 | 0.999997914989212 | TMEM170A | 1 | FALSE | FALSE |
| robust_up | BP | GO:0051412 | response to corticosterone | 1/1235 | 10/10880 | 0.700426618894716 | 0.999997914989212 | 0.999997914989212 | CCND1 | 1 | FALSE | FALSE |
| robust_up | BP | GO:0051481 | negative regulation of cytosolic calcium ion concentratio | 1/1235 | 10/10880 | 0.700426618894716 | 0.999997914989212 | 0.999997914989212 | NOS1 | 1 | FALSE | FALSE |
| robust_up | BP | GO:0051764 | actin crosslink formation | 1/1235 | 10/10880 | 0.700426618894716 | 0.999997914989212 | 0.999997914989212 | GAS2 | 1 | FALSE | FALSE |
| robust_up | BP | GO:0051775 | response to redox state | 1/1235 | 10/10880 | 0.700426618894716 | 0.999997914989212 | 0.999997914989212 | ADH5 | 1 | FALSE | FALSE |
| robust_up | BP | GO:0055064 | chloride ion homeostasis | 1/1235 | 10/10880 | 0.700426618894716 | 0.999997914989212 | 0.999997914989212 | SLC12A9 | 1 | FALSE | FALSE |
| robust_up | BP | GO:0060019 | radial glial cell differentiation | 1/1235 | 10/10880 | 0.700426618894716 | 0.999997914989212 | 0.999997914989212 | METRN | 1 | FALSE | FALSE |
| robust_up | BP | GO:0060576 | intestinal epithelial cell development | 1/1235 | 10/10880 | 0.700426618894716 | 0.999997914989212 | 0.999997914989212 | PRDM1 | 1 | FALSE | FALSE |
| robust_up | BP | GO:0060623 | regulation of chromosome condensation | 1/1235 | 10/10880 | 0.700426618894716 | 0.999997914989212 | 0.999997914989212 | CCNB1 | 1 | FALSE | FALSE |
| robust_up | BP | GO:0061687 | detoxification of inorganic compound | 1/1235 | 10/10880 | 0.700426618894716 | 0.999997914989212 | 0.999997914989212 | SLC30A1 | 1 | FALSE | FALSE |
| robust_up | BP | GO:0070593 | dendrite self-avoidance | 1/1235 | 10/10880 | 0.700426618894716 | 0.999997914989212 | 0.999997914989212 | EXT1 | 1 | FALSE | FALSE |
| robust_up | BP | GO:0070900 | mitochondrial tRNA modification | 1/1235 | 10/10880 | 0.700426618894716 | 0.999997914989212 | 0.999997914989212 | GTPBP3 | 1 | FALSE | FALSE |
| robust_up | BP | GO:0070914 | UV-damage excision repair | 1/1235 | 10/10880 | 0.700426618894716 | 0.999997914989212 | 0.999997914989212 | XPC | 1 | FALSE | FALSE |
| robust_up | BP | GO:0071236 | cellular response to antibiotic | 1/1235 | 10/10880 | 0.700426618894716 | 0.999997914989212 | 0.999997914989212 | MEF2C | 1 | FALSE | FALSE |
| robust_up | BP | GO:0071351 | cellular response to interleukin-18 | 1/1235 | 10/10880 | 0.700426618894716 | 0.999997914989212 | 0.999997914989212 | CASP1 | 1 | FALSE | FALSE |
| robust_up | BP | GO:0071625 | vocalization behavior | 1/1235 | 10/10880 | 0.700426618894716 | 0.999997914989212 | 0.999997914989212 | EXT1 | 1 | FALSE | FALSE |
| robust_up | BP | GO:0072584 | caveolin-mediated endocytosis | 1/1235 | 10/10880 | 0.700426618894716 | 0.999997914989212 | 0.999997914989212 | UNC119 | 1 | FALSE | FALSE |
| robust_up | BP | GO:0090042 | tubulin deacetylation | 1/1235 | 10/10880 | 0.700426618894716 | 0.999997914989212 | 0.999997914989212 | BEX4 | 1 | FALSE | FALSE |
| robust_up | BP | GO:0090189 | regulation of branching involved in ureteric bud morpho | 1/1235 | 10/10880 | 0.700426618894716 | 0.999997914989212 | 0.999997914989212 | MAGED1 | 1 | FALSE | FALSE |
| robust_up | BP | GO:0090311 | regulation of protein deacetylation | 1/1235 | 10/10880 | 0.700426618894716 | 0.999997914989212 | 0.999997914989212 | BEX4 | 1 | FALSE | FALSE |
| robust_up | BP | GO:0097354 | prenylation | 1/1235 | 10/10880 | 0.700426618894716 | 0.999997914989212 | 0.999997914989212 | FNTB | 1 | FALSE | FALSE |
| robust_up | BP | GO:0110095 | cellular detoxification of aldehyde | 1/1235 | 10/10880 | 0.700426618894716 | 0.999997914989212 | 0.999997914989212 | ADH5 | 1 | FALSE | FALSE |
| robust_up | BP | GO:1900044 | regulation of protein K63-linked ubiquitination | 1/1235 | 10/10880 | 0.700426618894716 | 0.999997914989212 | 0.999997914989212 | PARP10 | 1 | FALSE | FALSE |
| robust_up | BP | GO:1900373 | positive regulation of purine nucleotide biosynthetic pro | 1/1235 | 10/10880 | 0.700426618894716 | 0.999997914989212 | 0.999997914989212 | NDUFC2 | 1 | FALSE | FALSE |
| robust_up | BP | GO:1900452 | regulation of long-term synaptic depression | 1/1235 | 10/10880 | 0.700426618894716 | 0.999997914989212 | 0.999997914989212 | PENK | 1 | FALSE | FALSE |
| robust_up | BP | GO:1901031 | regulation of response to reactive oxygen species | 1/1235 | 10/10880 | 0.700426618894716 | 0.999997914989212 | 0.999997914989212 | SESN2 | 1 | FALSE | FALSE |
| robust_up | BP | GO:1901334 | lactone metabolic process | 1/1235 | 10/10880 | 0.700426618894716 | 0.999997914989212 | 0.999997914989212 | SLC23A2 | 1 | FALSE | FALSE |
| robust_up | BP | GO:1901741 | positive regulation of myoblast fusion | 1/1235 | 10/10880 | 0.700426618894716 | 0.999997914989212 | 0.999997914989212 | CXCL9 | 1 | FALSE | FALSE |
| robust_up | BP | GO:1902101 | positive regulation of metaphase/anaphase transition of | 1/1235 | 10/10880 | 0.700426618894716 | 0.999997914989212 | 0.999997914989212 | CDC23 | 1 | FALSE | FALSE |
| robust_up | BP | GO:1902965 | regulation of protein localization to early endosome | 1/1235 | 10/10880 | 0.700426618894716 | 0.999997914989212 | 0.999997914989212 | SORL1 | 1 | FALSE | FALSE |
| robust_up | BP | GO:1902966 | positive regulation of protein localization to early endo | 1/1235 | 10/10880 | 0.700426618894716 | 0.999997914989212 | 0.999997914989212 | SORL1 | 1 | FALSE | FALSE |
| robust_up | BP | GO:1903108 | regulation of mitochondrial transcription | 1/1235 | 10/10880 | 0.700426618894716 | 0.999997914989212 | 0.999997914989212 | CHCHD10 | 1 | FALSE | FALSE |
| robust_up | BP | GO:1903332 | regulation of protein folding | 1/1235 | 10/10880 | 0.700426618894716 | 0.999997914989212 | 0.999997914989212 | DNAJB2 | 1 | FALSE | FALSE |
| robust_up | BP | GO:1903861 | positive regulation of dendrite extension | 1/1235 | 10/10880 | 0.700426618894716 | 0.999997914989212 | 0.999997914989212 | SLC23A2 | 1 | FALSE | FALSE |
| robust_up | BP | GO:1904406 | negative regulation of nitric oxide metabolic process | 1/1235 | 10/10880 | 0.700426618894716 | 0.999997914989212 | 0.999997914989212 | DYNLL1 | 1 | FALSE | FALSE |
| robust_up | BP | GO:1904627 | response to phorbol 13-acetate 12-myristate | 1/1235 | 10/10880 | 0.700426618894716 | 0.999997914989212 | 0.999997914989212 | ANXA7 | 1 | FALSE | FALSE |

| set | ONTOLOGY | ID | Description | GeneRatio | BgRatio | pvalue | p.adjust | qvalue | geneID | Count | contains_NPPA | contains_NPPB |
|---|---|---|---|---|---|---|---|---|---|---|---|---|
| robust_up | BP | GO:1904666 | regulation of ubiquitin protein ligase activity | 1/1235 | 10/10880 | 0.700426618894716 | 0.999997914989212 | 0.999997914989212 | MAD2L1 | 1 | FALSE | FALSE |
| robust_up | BP | GO:1905288 | vascular associated smooth muscle cell apoptotic proces | 1/1235 | 10/10880 | 0.700426618894716 | 0.999997914989212 | 0.999997914989212 | RBM10 | 1 | FALSE | FALSE |
| robust_up | BP | GO:1905456 | regulation of lymphoid progenitor cell differentiation | 1/1235 | 10/10880 | 0.700426618894716 | 0.999997914989212 | 0.999997914989212 | ZNHIT1 | 1 | FALSE | FALSE |
| robust_up | BP | GO:1905459 | regulation of vascular associated smooth muscle cell apo | 1/1235 | 10/10880 | 0.700426618894716 | 0.999997914989212 | 0.999997914989212 | RBM10 | 1 | FALSE | FALSE |
| robust_up | BP | GO:1990144 | intrinsic apoptotic signaling pathway in response to hypo | 1/1235 | 10/10880 | 0.700426618894716 | 0.999997914989212 | 0.999997914989212 | NOL3 | 1 | FALSE | FALSE |
| robust_up | BP | GO:1990481 | mRNA pseudouridine synthesis | 1/1235 | 10/10880 | 0.700426618894716 | 0.999997914989212 | 0.999997914989212 | TRUB1 | 1 | FALSE | FALSE |
| robust_up | BP | GO:2000234 | positive regulation of rRNA processing | 1/1235 | 10/10880 | 0.700426618894716 | 0.999997914989212 | 0.999997914989212 | SIRT7 | 1 | FALSE | FALSE |
| robust_up | BP | GO:2000392 | regulation of lamellipodium morphogenesis | 1/1235 | 10/10880 | 0.700426618894716 | 0.999997914989212 | 0.999997914989212 | ENPP2 | 1 | FALSE | FALSE |
| robust_up | BP | GO:2001171 | positive regulation of ATP biosynthetic process | 1/1235 | 10/10880 | 0.700426618894716 | 0.999997914989212 | 0.999997914989212 | NDUFC2 | 1 | FALSE | FALSE |
| robust_up | BP | GO:2001241 | positive regulation of extrinsic apoptotic signaling pathw | 1/1235 | 10/10880 | 0.700426618894716 | 0.999997914989212 | 0.999997914989212 | INHBA | 1 | FALSE | FALSE |
| robust_up | BP | GO:2001256 | regulation of store-operated calcium entry | 1/1235 | 10/10880 | 0.700426618894716 | 0.999997914989212 | 0.999997914989212 | HOMER2 | 1 | FALSE | FALSE |
| robust_up | BP | GO:0045807 | positive regulation of endocytosis | 12/1235 | 118/10880 | 0.700656160051615 | 0.999997914989212 | 0.999997914989212 | APOA1/BICD1/PTPRC/APLN/SFRP4/LYAR/SOD1/B2M/CLU | 12 | FALSE | FALSE |
| robust_up | BP | GO:0043124 | negative regulation of canonical NF-kappaB signal trans | 8/1235 | 80/10880 | 0.700862737642853 | 0.999997914989212 | 0.999997914989212 | NLRX1/PRMT2/ESR1/USP20/RBX1/CASP8/TMC8/CARD8 | 8 | FALSE | FALSE |
| robust_up | BP | GO:0097530 | granulocyte migration | 8/1235 | 80/10880 | 0.700862737642853 | 0.999997914989212 | 0.999997914989212 | JAM3/JAML/IL34/CXCL9/ADAM8/C1QBP/MDK/CD74 | 8 | FALSE | FALSE |
| robust_up | BP | GO:0006623 | protein targeting to vacuole | 5/1235 | 51/10880 | 0.701781518799853 | 0.999997914989212 | 0.999997914989212 | SORL1/NAGPA/VPS8/CLU/GGA3 | 5 | FALSE | FALSE |
| robust_up | BP | GO:0022600 | digestive system process | 5/1235 | 51/10880 | 0.701781518799853 | 0.999997914989212 | 0.999997914989212 | APOA1/EPB41/TYMP/MDK/SLC26A6 | 5 | FALSE | FALSE |
| robust_up | BP | GO:0043266 | regulation of potassium ion transport | 5/1235 | 51/10880 | 0.701781518799853 | 0.999997914989212 | 0.999997914989212 | NPPA/SUMO1/NOS1/RGS4/BIN1 | 5 | TRUE | FALSE |
| robust_up | BP | GO:2001244 | positive regulation of intrinsic apoptotic signaling pathw | 5/1235 | 51/10880 | 0.701781518799853 | 0.999997914989212 | 0.999997914989212 | BAX/SOD1/CLU/RAD9A/BBC3 | 5 | FALSE | FALSE |
| robust_up | BP | GO:0009166 | nucleotide catabolic process | 14/1235 | 137/10880 | 0.702512995394577 | 0.999997914989212 | 0.999997914989212 | UNG/HPRT1/DNPH1/XPO4/PFKL/TYMP/NT5M/GAPDH/U | 14 | FALSE | FALSE |
| robust_up | BP | GO:0050920 | regulation of chemotaxis | 14/1235 | 137/10880 | 0.702512995394577 | 0.999997914989212 | 0.999997914989212 | JAM3/SEMA5A/HSPB1/IL34/SMOC2/C1QBP/MDK/F3/FG | 14 | FALSE | FALSE |
| robust_up | BP | GO:0006936 | muscle contraction | 27/1235 | 258/10880 | 0.704054743323956 | 0.999997914989212 | 0.999997914989212 | SCN2B/MYOCD/RGS2/NPPA/MYL2/PABPN1/BBS2/TNNI3 | 27 | TRUE | FALSE |
| robust_up | BP | GO:0002366 | leukocyte activation involved in immune response | 19/1235 | 184/10880 | 0.704952929105156 | 0.999997914989212 | 0.999997914989212 | UNG/SPN/STAT4/PARP3/PTPRC/MDK/PTGDS/KMT5C/SH | 19 | FALSE | FALSE |
| robust_up | BP | GO:0032943 | mononuclear cell proliferation | 19/1235 | 184/10880 | 0.704952929105156 | 0.999997914989212 | 0.999997914989212 | BAX/HPRT1/TNFRSF4/SPN/INPP5D/PTPRC/TSPAN32/P | 19 | FALSE | FALSE |
| robust_up | BP | GO:0097191 | extrinsic apoptotic signaling pathway | 19/1235 | 184/10880 | 0.704952929105156 | 0.999997914989212 | 0.999997914989212 | BAX/CRADD/UNC5B/PTPRC/IFI6/ITM2C/NOL3/INHBA/F | 19 | FALSE | FALSE |
| robust_up | BP | GO:0014032 | neural crest cell development | 6/1235 | 61/10880 | 0.705372725815144 | 0.999997914989212 | 0.999997914989212 | SEMA5A/KLHL12/SEMA5B/PDCD6/HAND2/SEMA6C | 6 | FALSE | FALSE |
| robust_up | BP | GO:0030901 | midbrain development | 6/1235 | 61/10880 | 0.705372725815144 | 0.999997914989212 | 0.999997914989212 | DYNLL1/FZD1/S100A1/WLS/KDM2B/UQCRQ | 6 | FALSE | FALSE |
| robust_up | BP | GO:0090090 | negative regulation of canonical Wnt signaling pathway | 11/1235 | 109/10880 | 0.705881937007595 | 0.999997914989212 | 0.999997914989212 | NPPA/DACT3/DACT1/SFRP4/FZD1/MDK/CBY1/RBX1/CT | 11 | TRUE | FALSE |
| robust_up | BP | GO:0000303 | response to superoxide | 2/1235 | 21/10880 | 0.706487703049218 | 0.999997914989212 | 0.999997914989212 | SOD1/SOD3 | 2 | FALSE | FALSE |
| robust_up | BP | GO:0002097 | tRNA wobble base modification | 2/1235 | 21/10880 | 0.706487703049218 | 0.999997914989212 | 0.999997914989212 | GTPBP3/ADAT2 | 2 | FALSE | FALSE |
| robust_up | BP | GO:0002363 | alpha-beta T cell lineage commitment | 2/1235 | 21/10880 | 0.706487703049218 | 0.999997914989212 | 0.999997914989212 | SPN/LGALS1 | 2 | FALSE | FALSE |
| robust_up | BP | GO:0006024 | glycosaminoglycan biosynthetic process | 2/1235 | 21/10880 | 0.706487703049218 | 0.999997914989212 | 0.999997914989212 | EXT1/XYLT2 | 2 | FALSE | FALSE |
| robust_up | BP | GO:0006882 | intracellular zinc ion homeostasis | 2/1235 | 21/10880 | 0.706487703049218 | 0.999997914989212 | 0.999997914989212 | SLC30A1/TMC8 | 2 | FALSE | FALSE |
| robust_up | BP | GO:0007212 | G protein-coupled dopamine receptor signaling pathway | 2/1235 | 21/10880 | 0.706487703049218 | 0.999997914989212 | 0.999997914989212 | GNA14/RGS4 | 2 | FALSE | FALSE |
| robust_up | BP | GO:0021988 | olfactory lobe development | 2/1235 | 21/10880 | 0.706487703049218 | 0.999997914989212 | 0.999997914989212 | EXT1/TTC8 | 2 | FALSE | FALSE |
| robust_up | BP | GO:0030517 | negative regulation of axon extension | 2/1235 | 21/10880 | 0.706487703049218 | 0.999997914989212 | 0.999997914989212 | SEMA5A/SEMA6C | 2 | FALSE | FALSE |
| robust_up | BP | GO:0032400 | melanosome localization | 2/1235 | 21/10880 | 0.706487703049218 | 0.999997914989212 | 0.999997914989212 | BBS2/BLOC1S5 | 2 | FALSE | FALSE |
| robust_up | BP | GO:0032925 | regulation of activin receptor signaling pathway | 2/1235 | 21/10880 | 0.706487703049218 | 0.999997914989212 | 0.999997914989212 | ACVR2A/DAND5 | 2 | FALSE | FALSE |
| robust_up | BP | GO:0033032 | regulation of myeloid cell apoptotic process | 2/1235 | 21/10880 | 0.706487703049218 | 0.999997914989212 | 0.999997914989212 | IRF7/MEF2C | 2 | FALSE | FALSE |
| robust_up | BP | GO:0033622 | integrin activation | 2/1235 | 21/10880 | 0.706487703049218 | 0.999997914989212 | 0.999997914989212 | JAM3/COL16A1 | 2 | FALSE | FALSE |
| robust_up | BP | GO:0033688 | regulation of osteoblast proliferation | 2/1235 | 21/10880 | 0.706487703049218 | 0.999997914989212 | 0.999997914989212 | ATRAID/CTHRC1 | 2 | FALSE | FALSE |
| robust_up | BP | GO:0034138 | toll-like receptor 3 signaling pathway | 2/1235 | 21/10880 | 0.706487703049218 | 0.999997914989212 | 0.999997914989212 | RNF170/OAS1 | 2 | FALSE | FALSE |
| robust_up | BP | GO:0034391 | regulation of smooth muscle cell apoptotic process | 2/1235 | 21/10880 | 0.706487703049218 | 0.999997914989212 | 0.999997914989212 | ESR1/RBM10 | 2 | FALSE | FALSE |
| robust_up | BP | GO:0034453 | microtubule anchoring | 2/1235 | 21/10880 | 0.706487703049218 | 0.999997914989212 | 0.999997914989212 | BICD1/CEP19 | 2 | FALSE | FALSE |
| robust_up | BP | GO:0035493 | SNARE complex assembly | 2/1235 | 21/10880 | 0.706487703049218 | 0.999997914989212 | 0.999997914989212 | VPS8/SNCA | 2 | FALSE | FALSE |
| robust_up | BP | GO:0042790 | nucleolar large rRNA transcription by RNA polymerase I | 2/1235 | 21/10880 | 0.706487703049218 | 0.999997914989212 | 0.999997914989212 | SIRT7/GTF2H5 | 2 | FALSE | FALSE |
| robust_up | BP | GO:0043555 | regulation of translation in response to stress | 2/1235 | 21/10880 | 0.706487703049218 | 0.999997914989212 | 0.999997914989212 | IMPACT/SESN2 | 2 | FALSE | FALSE |
| robust_up | BP | GO:0045662 | negative regulation of myoblast differentiation | 2/1235 | 21/10880 | 0.706487703049218 | 0.999997914989212 | 0.999997914989212 | EID2B/TMEM182 | 2 | FALSE | FALSE |
| robust_up | BP | GO:0046461 | neutral lipid catabolic process | 2/1235 | 21/10880 | 0.706487703049218 | 0.999997914989212 | 0.999997914989212 | SORL1/PNPLA4 | 2 | FALSE | FALSE |
| robust_up | BP | GO:0046464 | acylglycerol catabolic process | 2/1235 | 21/10880 | 0.706487703049218 | 0.999997914989212 | 0.999997914989212 | SORL1/PNPLA4 | 2 | FALSE | FALSE |
| robust_up | BP | GO:0046475 | glycerophospholipid catabolic process | 2/1235 | 21/10880 | 0.706487703049218 | 0.999997914989212 | 0.999997914989212 | GPCPD1/ENPP2 | 2 | FALSE | FALSE |
| robust_up | BP | GO:0048015 | phosphatidylinositol-mediated signaling | 2/1235 | 21/10880 | 0.706487703049218 | 0.999997914989212 | 0.999997914989212 | PIK3C2B/PLCB2 | 2 | FALSE | FALSE |
| robust_up | BP | GO:0050686 | negative regulation of mRNA processing | 2/1235 | 21/10880 | 0.706487703049218 | 0.999997914989212 | 0.999997914989212 | C1QBP/RBM10 | 2 | FALSE | FALSE |
| robust_up | BP | GO:0051904 | pigment granule transport | 2/1235 | 21/10880 | 0.706487703049218 | 0.999997914989212 | 0.999997914989212 | BBS2/BLOC1S5 | 2 | FALSE | FALSE |
| robust_up | BP | GO:0051905 | establishment of pigment granule localization | 2/1235 | 21/10880 | 0.706487703049218 | 0.999997914989212 | 0.999997914989212 | BBS2/BLOC1S5 | 2 | FALSE | FALSE |
| robust_up | BP | GO:0060586 | multicellular organismal-level iron ion homeostasis | 2/1235 | 21/10880 | 0.706487703049218 | 0.999997914989212 | 0.999997914989212 | FECH/B2M | 2 | FALSE | FALSE |
| robust_up | BP | GO:0070723 | response to cholesterol | 2/1235 | 21/10880 | 0.706487703049218 | 0.999997914989212 | 0.999997914989212 | OSBPL7/INHBA | 2 | FALSE | FALSE |
| robust_up | BP | GO:0071875 | adrenergic receptor signaling pathway | 2/1235 | 21/10880 | 0.706487703049218 | 0.999997914989212 | 0.999997914989212 | RGS2/ARRDC3 | 2 | FALSE | FALSE |
| robust_up | BP | GO:1904994 | regulation of leukocyte adhesion to vascular endothelial | 2/1235 | 21/10880 | 0.706487703049218 | 0.999997914989212 | 0.999997914989212 | ITGA4/MDK | 2 | FALSE | FALSE |
| robust_up | BP | GO:2000786 | positive regulation of autophagosome assembly | 2/1235 | 21/10880 | 0.706487703049218 | 0.999997914989212 | 0.999997914989212 | PIP4K2B/MOAP1 | 2 | FALSE | FALSE |
| robust_up | BP | GO:0000082 | G1/S transition of mitotic cell cycle | 18/1235 | 175/10880 | 0.70788229483941 | 0.999997914989212 | 0.999997914989212 | CCND1/RPS27L/PRMT2/DACT1/CDC25A/MNAT1/ECD/CC | 18 | FALSE | FALSE |
| robust_up | BP | GO:0045927 | positive regulation of growth | 18/1235 | 175/10880 | 0.70788229483941 | 0.999997914989212 | 0.999997914989212 | SEMA5A/DNPH1/BBS2/HPN/CACNA2D2/ARMC10/PAK1/ | 18 | FALSE | FALSE |
| robust_up | BP | GO:0007346 | regulation of mitotic cell cycle | 40/1235 | 378/10880 | 0.708346467941571 | 0.999997914989212 | 0.999997914989212 | CCND1/ZNF268/BRSK1/TOM1L2/RPS27L/PRMT2/PKIA/ | 40 | FALSE | FALSE |

| set | ONTOLOGY | ID | Description | GeneRatio | BgRatio | pvalue | p.adjust | qvalue | geneID | Count | contains_NPPA | contains_NPPB |
|---|---|---|---|---|---|---|---|---|---|---|---|---|
| robust_up | BP | GO:0008585 | female gonad development | 7/1235 | 71/10880 | 0.709601859941435 | 0.999997914989212 | 0.999997914989212 | BAX/GAS2/ESR1/SOD1/GNRH1/INHBA/KIT | 7 | FALSE | FALSE |
| robust_up | BP | GO:0060260 | regulation of transcription initiation by RNA polymerase | 7/1235 | 71/10880 | 0.709601859941435 | 0.999997914989212 | 0.999997914989212 | MED11/MED18/PAXIP1/MED22/MED31/MED30/ZNHIT1 | 7 | FALSE | FALSE |
| robust_up | BP | GO:0050804 | modulation of chemical synaptic transmission | 32/1235 | 305/10880 | 0.710942402963222 | 0.999997914989212 | 0.999997914989212 | NCDN/FRRS1L/CAMK2B/GRM1/BRSK1/GFAP/MME/DGK | 32 | FALSE | FALSE |
| robust_up | BP | GO:0050714 | positive regulation of protein secretion | 10/1235 | 100/10880 | 0.711887719405688 | 0.999997914989212 | 0.999997914989212 | VSNL1/DYNLL1/NR0B2/ADAM8/APBB3/WLS/GPR27/VE | 10 | FALSE | FALSE |
| robust_up | BP | GO:0045089 | positive regulation of innate immune response | 31/1235 | 296/10880 | 0.712384040383687 | 0.999997914989212 | 0.999997914989212 | NLRX1/PCBP2/ADAM8/LYPLAL1/ATAT1/RNF170/NLRC5/ | 31 | FALSE | FALSE |
| robust_up | BP | GO:0002027 | regulation of heart rate | 8/1235 | 81/10880 | 0.714154715883556 | 0.999997914989212 | 0.999997914989212 | SCN2B/NPPA/IRX5/APLN/RGS4/TNNI3K/KCNJ3/BIN1 | 8 | TRUE | FALSE |
| robust_up | BP | GO:0002286 | T cell activation involved in immune response | 8/1235 | 81/10880 | 0.714154715883556 | 0.999997914989212 | 0.999997914989212 | SPN/STAT4/MDK/SHB/MEN1/HLA-DMB/CD74/LGALS1 | 8 | FALSE | FALSE |
| robust_up | BP | GO:0044093 | positive regulation of molecular function | 38/1235 | 361/10880 | 0.716769702659676 | 0.999997914989212 | 0.999997914989212 | CCDC125/UNC119/THY1/ARRDC3/PABPN1/RFC4/EDF1/[illegible] | 38 | FALSE | FALSE |
| robust_up | BP | GO:0048639 | positive regulation of developmental growth | 11/1235 | 110/10880 | 0.717267936681404 | 0.999997914989212 | 0.999997914989212 | SEMA5A/BBS2/CACNA2D2/PAK1/SLC23A2/FOXS1/MEF2 | 11 | FALSE | FALSE |
| robust_up | BP | GO:0009266 | response to temperature stimulus | 13/1235 | 129/10880 | 0.717376262097697 | 0.999997914989212 | 0.999997914989212 | SCN2B/HSPB1/SLC25A27/ALDH18A1/ACADM/RNF170/S | 13 | FALSE | FALSE |
| robust_up | BP | GO:0001755 | neural crest cell migration | 4/1235 | 42/10880 | 0.717651442244509 | 0.999997914989212 | 0.999997914989212 | SEMA5A/SEMA5B/HAND2/SEMA6C | 4 | FALSE | FALSE |
| robust_up | BP | GO:0007193 | adenylate cyclase-inhibiting G protein-coupled receptor | 4/1235 | 42/10880 | 0.717651442244509 | 0.999997914989212 | 0.999997914989212 | RGS2/GRM1/APLN/CHRM2 | 4 | FALSE | FALSE |
| robust_up | BP | GO:0031100 | animal organ regeneration | 4/1235 | 42/10880 | 0.717651442244509 | 0.999997914989212 | 0.999997914989212 | CCND1/NR0B2/SLC22A4/BAK1 | 4 | FALSE | FALSE |
| robust_up | BP | GO:0032210 | regulation of telomere maintenance via telomerase | 4/1235 | 42/10880 | 0.717651442244509 | 0.999997914989212 | 0.999997914989212 | PARP3/FBXO4/HNRNPD/DCP2 | 4 | FALSE | FALSE |
| robust_up | BP | GO:0045453 | bone resorption | 4/1235 | 42/10880 | 0.717651442244509 | 0.999997914989212 | 0.999997914989212 | NCDN/EXT1/ADAM8/INPP5D | 4 | FALSE | FALSE |
| robust_up | BP | GO:0070613 | regulation of protein processing | 4/1235 | 42/10880 | 0.717651442244509 | 0.999997914989212 | 0.999997914989212 | PRKACB/HPN/ADAM8/SIRT4 | 4 | FALSE | FALSE |
| robust_up | BP | GO:0097720 | calcineurin-mediated signaling | 4/1235 | 42/10880 | 0.717651442244509 | 0.999997914989212 | 0.999997914989212 | HOMER2/CAMTA1/CIB1/CHERP | 4 | FALSE | FALSE |
| robust_up | BP | GO:1901379 | regulation of potassium ion transmembrane transport | 4/1235 | 42/10880 | 0.717651442244509 | 0.999997914989212 | 0.999997914989212 | NPPA/SUMO1/RGS4/BIN1 | 4 | TRUE | FALSE |
| robust_up | BP | GO:0099177 | regulation of trans-synaptic signaling | 32/1235 | 306/10880 | 0.717874392111404 | 0.999997914989212 | 0.999997914989212 | NCDN/FRRS1L/CAMK2B/GRM1/BRSK1/GFAP/MME/DGK | 32 | FALSE | FALSE |
| robust_up | BP | GO:0008631 | intrinsic apoptotic signaling pathway in response to oxid | 5/1235 | 52/10880 | 0.718162589727436 | 0.999997914989212 | 0.999997914989212 | HSPB1/FZD1/SOD1/NOL3/NME5 | 5 | FALSE | FALSE |
| robust_up | BP | GO:0045005 | DNA-templated DNA replication maintenance of fidelity | 5/1235 | 52/10880 | 0.718162589727436 | 0.999997914989212 | 0.999997914989212 | RECQL/DYNLL1/HLTF/SETMAR/PRIMPOL | 5 | FALSE | FALSE |
| robust_up | BP | GO:0045669 | positive regulation of osteoblast differentiation | 5/1235 | 52/10880 | 0.718162589727436 | 0.999997914989212 | 0.999997914989212 | ATRAID/FZD1/ACVR2A/MEF2C/CTHRC1 | 5 | FALSE | FALSE |
| robust_up | BP | GO:0046847 | filopodium assembly | 5/1235 | 52/10880 | 0.718162589727436 | 0.999997914989212 | 0.999997914989212 | FGD1/FMNL3/FSCN1/FGD3/AGRN | 5 | FALSE | FALSE |
| robust_up | BP | GO:0071384 | cellular response to corticosteroid stimulus | 5/1235 | 52/10880 | 0.718162589727436 | 0.999997914989212 | 0.999997914989212 | FECH/NR3C1/CASP9/SRD5A1/MT-ND3 | 5 | FALSE | FALSE |
| robust_up | BP | GO:0006970 | response to osmotic stress | 6/1235 | 62/10880 | 0.720343907127133 | 0.999997914989212 | 0.999997914989212 | BAX/TRPV3/CLCN2/CASP1/ARHGEF2/ITGA2 | 6 | FALSE | FALSE |
| robust_up | BP | GO:0032786 | positive regulation of DNA-templated transcription, elon | 6/1235 | 62/10880 | 0.720343907127133 | 0.999997914989212 | 0.999997914989212 | MED11/HMGN1/MED18/MED22/MED31/MED30 | 6 | FALSE | FALSE |
| robust_up | BP | GO:0045638 | negative regulation of myeloid cell differentiation | 6/1235 | 62/10880 | 0.720343907127133 | 0.999997914989212 | 0.999997914989212 | HMGB3/INPP5D/LRRC17/PRMT1/INHBA/CIB1 | 6 | FALSE | FALSE |
| robust_up | BP | GO:0051588 | regulation of neurotransmitter transport | 6/1235 | 62/10880 | 0.720343907127133 | 0.999997914989212 | 0.999997914989212 | GFAP/NOS1/SLC30A1/CAMK2A/MEF2C/SNCA | 6 | FALSE | FALSE |
| robust_up | BP | GO:0006904 | vesicle docking involved in exocytosis | 3/1235 | 32/10880 | 0.720446201877053 | 0.999997914989212 | 0.999997914989212 | SNPH/SYTL2/PPFIA3 | 3 | FALSE | FALSE |
| robust_up | BP | GO:0010770 | positive regulation of cell morphogenesis | 3/1235 | 32/10880 | 0.720446201877053 | 0.999997914989212 | 0.999997914989212 | CAMK2B/MAPRE3/SLC30A1 | 3 | FALSE | FALSE |
| robust_up | BP | GO:0033280 | response to vitamin D | 3/1235 | 32/10880 | 0.720446201877053 | 0.999997914989212 | 0.999997914989212 | GDAP1/PENK/SLC22A4 | 3 | FALSE | FALSE |
| robust_up | BP | GO:0040001 | establishment of mitotic spindle localization | 3/1235 | 32/10880 | 0.720446201877053 | 0.999997914989212 | 0.999997914989212 | MAD2L1/HDAC3/NSFL1C | 3 | FALSE | FALSE |
| robust_up | BP | GO:0045940 | positive regulation of steroid metabolic process | 3/1235 | 32/10880 | 0.720446201877053 | 0.999997914989212 | 0.999997914989212 | APOA1/FGF1/SCP2 | 3 | FALSE | FALSE |
| robust_up | BP | GO:0045943 | positive regulation of transcription by RNA polymerase I | 3/1235 | 32/10880 | 0.720446201877053 | 0.999997914989212 | 0.999997914989212 | SIRT7/LYAR/ACTR6 | 3 | FALSE | FALSE |
| robust_up | BP | GO:0046850 | regulation of bone remodeling | 3/1235 | 32/10880 | 0.720446201877053 | 0.999997914989212 | 0.999997914989212 | ADAM8/INPP5D/MDK | 3 | FALSE | FALSE |
| robust_up | BP | GO:0050885 | neuromuscular process controlling balance | 3/1235 | 32/10880 | 0.720446201877053 | 0.999997914989212 | 0.999997914989212 | CAMTA1/BLOC1S4/FOXS1 | 3 | FALSE | FALSE |
| robust_up | BP | GO:0051150 | regulation of smooth muscle cell differentiation | 3/1235 | 32/10880 | 0.720446201877053 | 0.999997914989212 | 0.999997914989212 | MYOCD/EFEMP2/KIT | 3 | FALSE | FALSE |
| robust_up | BP | GO:0060251 | regulation of glial cell proliferation | 3/1235 | 32/10880 | 0.720446201877053 | 0.999997914989212 | 0.999997914989212 | GFAP/ATXN1/VEGFC | 3 | FALSE | FALSE |
| robust_up | BP | GO:0070232 | regulation of T cell apoptotic process | 3/1235 | 32/10880 | 0.720446201877053 | 0.999997914989212 | 0.999997914989212 | ADAM8/BBC3/GPAM | 3 | FALSE | FALSE |
| robust_up | BP | GO:0071827 | plasma lipoprotein particle organization | 3/1235 | 32/10880 | 0.720446201877053 | 0.999997914989212 | 0.999997914989212 | PRKACB/APOA1/FECH | 3 | FALSE | FALSE |
| robust_up | BP | GO:0097242 | amyloid-beta clearance | 3/1235 | 32/10880 | 0.720446201877053 | 0.999997914989212 | 0.999997914989212 | MYOCD/MME/CLU | 3 | FALSE | FALSE |
| robust_up | BP | GO:2000765 | regulation of cytoplasmic translation | 3/1235 | 32/10880 | 0.720446201877053 | 0.999997914989212 | 0.999997914989212 | IMPACT/HNRNPD/CPEB3 | 3 | FALSE | FALSE |
| robust_up | BP | GO:2001239 | regulation of extrinsic apoptotic signaling pathway in ab | 3/1235 | 32/10880 | 0.720446201877053 | 0.999997914989212 | 0.999997914989212 | UNC5B/IFI6/INHBA | 3 | FALSE | FALSE |
| robust_up | BP | GO:0043123 | positive regulation of canonical NF-kappaB signal transd | 19/1235 | 186/10880 | 0.722588850722227 | 0.999997914989212 | 0.999997914989212 | TMED4/EDA2R/TRIM22/LURAP1L/GAPDH/WLS/C18orf3[illegible] | 19 | FALSE | FALSE |
| robust_up | BP | GO:0042742 | defense response to bacterium | 14/1235 | 139/10880 | 0.722848935980577 | 0.999997914989212 | 0.999997914989212 | GSDMB/SPN/GBP1/ISG15/OAS3/OAS1/OAS2/SLC30A1/ | 14 | FALSE | FALSE |
| robust_up | BP | GO:0050954 | sensory perception of mechanical stimulus | 10/1235 | 101/10880 | 0.723617418512529 | 0.999997914989212 | 0.999997914989212 | HPN/HOMER2/TMC7/SOD1/EML2/SRRM4/SLITRK6/ELM | 10 | FALSE | FALSE |
| robust_up | BP | GO:0010508 | positive regulation of autophagy | 16/1235 | 158/10880 | 0.724054096293776 | 0.999997914989212 | 0.999997914989212 | STK38L/TRIM22/SESN2/USP20/CAMKK2/CDK5RAP3/TP | 16 | FALSE | FALSE |
| robust_up | BP | GO:0060828 | regulation of canonical Wnt signaling pathway | 21/1235 | 205/10880 | 0.725136957903433 | 0.999997914989212 | 0.999997914989212 | SEMA5A/NPPA/TMEM9/DACT3/DACT1/SFRP4/FZD1/NL[illegible] | 21 | TRUE | FALSE |
| robust_up | BP | GO:0002688 | regulation of leukocyte chemotaxis | 8/1235 | 82/10880 | 0.727050925083758 | 0.999997914989212 | 0.999997914989212 | JAM3/IL34/C1QBP/MDK/VEGFC/PTN/LGMN/CD74 | 8 | FALSE | FALSE |
| robust_up | BP | GO:0007498 | mesoderm development | 8/1235 | 82/10880 | 0.727050925083758 | 0.999997914989212 | 0.999997914989212 | EXT1/IKZF1/IRX3/ACVR2A/WLS/DAND5/INHBA/ITGA2 | 8 | FALSE | FALSE |
| robust_up | BP | GO:0032008 | positive regulation of TOR signaling | 8/1235 | 82/10880 | 0.727050925083758 | 0.999997914989212 | 0.999997914989212 | F3/SESN2/HDAC3/PRMT1/RBX1/USP4/LAMTOR4/F10 | 8 | FALSE | FALSE |
| robust_up | BP | GO:0072089 | stem cell proliferation | 8/1235 | 82/10880 | 0.727050925083758 | 0.999997914989212 | 0.999997914989212 | PTPRC/SHB/VEGFC/BABAM1/HMGB2/IFT80/NDUFS6/NK | 8 | FALSE | FALSE |
| robust_up | BP | GO:0090288 | negative regulation of cellular response to growth factor | 8/1235 | 82/10880 | 0.727050925083758 | 0.999997914989212 | 0.999997914989212 | SORL1/APLN/FZD1/PDCD6/HTRA1/DAND5/PRMT1/UBE2 | 8 | FALSE | FALSE |
| robust_up | BP | GO:0061458 | reproductive system development | 20/1235 | 196/10880 | 0.728029153953813 | 0.999997914989212 | 0.999997914989212 | BAX/MYOCD/IRX5/CCND1/GAS2/AGO4/WDR48/ESR1/S | 20 | FALSE | FALSE |
| robust_up | BP | GO:1902105 | regulation of leukocyte differentiation | 22/1235 | 215/10880 | 0.730485527771288 | 0.999997914989212 | 0.999997914989212 | IL34/HMGB3/TCF7/PRDM1/ADAM8/INPP5D/LRRC17/PT | 22 | FALSE | FALSE |
| robust_up | BP | GO:0000305 | response to oxygen radical | 2/1235 | 22/10880 | 0.730814006936811 | 0.999997914989212 | 0.999997914989212 | SOD1/SOD3 | 2 | FALSE | FALSE |
| robust_up | BP | GO:0002092 | positive regulation of receptor internalization | 2/1235 | 22/10880 | 0.730814006936811 | 0.999997914989212 | 0.999997914989212 | APLN/SFRP4 | 2 | FALSE | FALSE |
| robust_up | BP | GO:0006851 | mitochondrial calcium ion transmembrane transport | 2/1235 | 22/10880 | 0.730814006936811 | 0.999997914989212 | 0.999997914989212 | GHITM/MCUR1 | 2 | FALSE | FALSE |
| robust_up | BP | GO:0009649 | entrainment of circadian clock | 2/1235 | 22/10880 | 0.730814006936811 | 0.999997914989212 | 0.999997914989212 | CRY2/MTA1 | 2 | FALSE | FALSE |
| robust_up | BP | GO:0010758 | regulation of macrophage chemotaxis | 2/1235 | 22/10880 | 0.730814006936811 | 0.999997914989212 | 0.999997914989212 | IL34/MDK | 2 | FALSE | FALSE |
| robust_up | BP | GO:0032607 | interferon-alpha production | 2/1235 | 22/10880 | 0.730814006936811 | 0.999997914989212 | 0.999997914989212 | IRF7/IFIH1 | 2 | FALSE | FALSE |
| robust_up | BP | GO:0032647 | regulation of interferon-alpha production | 2/1235 | 22/10880 | 0.730814006936811 | 0.999997914989212 | 0.999997914989212 | IRF7/IFIH1 | 2 | FALSE | FALSE |

| set | ONTOLOGY | ID | Description | GeneRatio | BgRatio | pvalue | p.adjust | qvalue | geneID | Count | contains_NPPA | contains_NPPB |
|---|---|---|---|---|---|---|---|---|---|---|---|---|
| robust_up | BP | GO:0034390 | smooth muscle cell apoptotic process | 2/1235 | 22/10880 | 0.730814006936811 | 0.999997914989212 | 0.999997914989212 | ESR1/RBM10 | 2 | FALSE | FALSE |
| robust_up | BP | GO:0043369 | CD4-positive or CD8-positive, alpha-beta T cell lineage | 2/1235 | 22/10880 | 0.730814006936811 | 0.999997914989212 | 0.999997914989212 | SPN/LGALS1 | 2 | FALSE | FALSE |
| robust_up | BP | GO:0050860 | negative regulation of T cell receptor signaling pathway | 2/1235 | 22/10880 | 0.730814006936811 | 0.999997914989212 | 0.999997914989212 | THY1/GBP1 | 2 | FALSE | FALSE |
| robust_up | BP | GO:0051560 | mitochondrial calcium ion homeostasis | 2/1235 | 22/10880 | 0.730814006936811 | 0.999997914989212 | 0.999997914989212 | SLC25A27/MCUR1 | 2 | FALSE | FALSE |
| robust_up | BP | GO:0051788 | response to misfolded protein | 2/1235 | 22/10880 | 0.730814006936811 | 0.999997914989212 | 0.999997914989212 | CLU/AKIRIN2 | 2 | FALSE | FALSE |
| robust_up | BP | GO:0051875 | pigment granule localization | 2/1235 | 22/10880 | 0.730814006936811 | 0.999997914989212 | 0.999997914989212 | BBS2/BLOC1S5 | 2 | FALSE | FALSE |
| robust_up | BP | GO:0052372 | modulation by symbiont of entry into host | 2/1235 | 22/10880 | 0.730814006936811 | 0.999997914989212 | 0.999997914989212 | CD74/LGALS1 | 2 | FALSE | FALSE |
| robust_up | BP | GO:0055075 | potassium ion homeostasis | 2/1235 | 22/10880 | 0.730814006936811 | 0.999997914989212 | 0.999997914989212 | SLC12A9/ATP1A3 | 2 | FALSE | FALSE |
| robust_up | BP | GO:0090162 | establishment of epithelial cell polarity | 2/1235 | 22/10880 | 0.730814006936811 | 0.999997914989212 | 0.999997914989212 | TTC8/IFT20 | 2 | FALSE | FALSE |
| robust_up | BP | GO:0099558 | maintenance of synapse structure | 2/1235 | 22/10880 | 0.730814006936811 | 0.999997914989212 | 0.999997914989212 | CHCHD10/BSN | 2 | FALSE | FALSE |
| robust_up | BP | GO:1901099 | negative regulation of signal transduction in absence of | 2/1235 | 22/10880 | 0.730814006936811 | 0.999997914989212 | 0.999997914989212 | UNC5B/IFI6 | 2 | FALSE | FALSE |
| robust_up | BP | GO:1903077 | negative regulation of protein localization to plasma m | 2/1235 | 22/10880 | 0.730814006936811 | 0.999997914989212 | 0.999997914989212 | GBP1/LYPLAL1 | 2 | FALSE | FALSE |
| robust_up | BP | GO:1903902 | positive regulation of viral life cycle | 2/1235 | 22/10880 | 0.730814006936811 | 0.999997914989212 | 0.999997914989212 | CD74/LGALS1 | 2 | FALSE | FALSE |
| robust_up | BP | GO:2001240 | negative regulation of extrinsic apoptotic signaling path | 2/1235 | 22/10880 | 0.730814006936811 | 0.999997914989212 | 0.999997914989212 | UNC5B/IFI6 | 2 | FALSE | FALSE |
| robust_up | BP | GO:0045621 | positive regulation of lymphocyte differentiation | 9/1235 | 92/10880 | 0.730959583438665 | 0.999997914989212 | 0.999997914989212 | ADAM8/INPP5D/PTPRC/MDK/SHB/SMARCE1/NKAP/BRD | 9 | FALSE | FALSE |
| robust_up | BP | GO:0051208 | sequestering of calcium ion | 9/1235 | 92/10880 | 0.730959583438665 | 0.999997914989212 | 0.999997914989212 | BAX/THY1/CXCL9/PTPRC/GHITM/NOL3/PLCB2/CHERP/S | 9 | FALSE | FALSE |
| robust_up | BP | GO:0051261 | protein depolymerization | 9/1235 | 92/10880 | 0.730959583438665 | 0.999997914989212 | 0.999997914989212 | SEMA5A/KIF24/STMN1/MID1/CIB1/ARHGEF2/BBOF1/CC | 9 | FALSE | FALSE |
| robust_up | BP | GO:0002263 | cell activation involved in immune response | 19/1235 | 187/10880 | 0.731162162087419 | 0.999997914989212 | 0.999997914989212 | UNG/SPN/STAT4/PARP3/PTPRC/MDK/PTGDS/KMT5C/SH | 19 | FALSE | FALSE |
| robust_up | BP | GO:0006368 | transcription elongation by RNA polymerase II | 12/1235 | 121/10880 | 0.733078627662707 | 0.999997914989212 | 0.999997914989212 | MED11/RECQL5/TCEA2/GTF2F2/INTS3/MED18/RBX1/P | 12 | FALSE | FALSE |
| robust_up | BP | GO:0009144 | purine nucleoside triphosphate metabolic process | 21/1235 | 206/10880 | 0.733284502067646 | 0.999997914989212 | 0.999997914989212 | NDUFB8/NDUFV3/NMNAT1/XPO4/PFKL/NDUFB5/GUK1/ | 21 | FALSE | FALSE |
| robust_up | BP | GO:0070663 | regulation of leukocyte proliferation | 16/1235 | 159/10880 | 0.733288655486315 | 0.999997914989212 | 0.999997914989212 | IL34/TNFRSF4/SPN/INPP5D/PTPRC/TSPAN32/CCDC88B | 16 | FALSE | FALSE |
| robust_up | BP | GO:0006081 | aldehyde metabolic process | 5/1235 | 53/10880 | 0.733892885749464 | 0.999997914989212 | 0.999997914989212 | CLCN2/ADH5/RPIA/TKFC/RPE | 5 | FALSE | FALSE |
| robust_up | BP | GO:0031146 | SCF-dependent proteasomal ubiquitin-dependent protei | 5/1235 | 53/10880 | 0.733892885749464 | 0.999997914989212 | 0.999997914989212 | FBXO4/DMAC2/FBXL6/RBX1/SKP2 | 5 | FALSE | FALSE |
| robust_up | BP | GO:0032233 | positive regulation of actin filament bundle assembly | 5/1235 | 53/10880 | 0.733892885749464 | 0.999997914989212 | 0.999997914989212 | APOA1/FHOD3/EVL/PAK1/LIMCH1 | 5 | FALSE | FALSE |
| robust_up | BP | GO:0032387 | negative regulation of intracellular transport | 5/1235 | 53/10880 | 0.733892885749464 | 0.999997914989212 | 0.999997914989212 | MDFIC/PKIA/SUMO1/RBM10/HDAC3 | 5 | FALSE | FALSE |
| robust_up | BP | GO:0042306 | regulation of protein import into nucleus | 5/1235 | 53/10880 | 0.733892885749464 | 0.999997914989212 | 0.999997914989212 | MDFIC/PKIA/SUMO1/HDAC3/DMAP1 | 5 | FALSE | FALSE |
| robust_up | BP | GO:1900024 | regulation of substrate adhesion-dependent cell spreadi | 5/1235 | 53/10880 | 0.733892885749464 | 0.999997914989212 | 0.999997914989212 | APOA1/GBP1/C1QBP/MDK/CIB1 | 5 | FALSE | FALSE |
| robust_up | BP | GO:0000076 | DNA replication checkpoint signaling | 1/1235 | 11/10880 | 0.734462785009254 | 0.999997914989212 | 0.999997914989212 | RAD9A | 1 | FALSE | FALSE |
| robust_up | BP | GO:0001325 | formation of extrachromosomal circular DNA | 1/1235 | 11/10880 | 0.734462785009254 | 0.999997914989212 | 0.999997914989212 | SLX4 | 1 | FALSE | FALSE |
| robust_up | BP | GO:0001682 | tRNA 5'-leader removal | 1/1235 | 11/10880 | 0.734462785009254 | 0.999997914989212 | 0.999997914989212 | POP5 | 1 | FALSE | FALSE |
| robust_up | BP | GO:0001759 | organ induction | 1/1235 | 11/10880 | 0.734462785009254 | 0.999997914989212 | 0.999997914989212 | FGF1 | 1 | FALSE | FALSE |
| robust_up | BP | GO:0002371 | dendritic cell cytokine production | 1/1235 | 11/10880 | 0.734462785009254 | 0.999997914989212 | 0.999997914989212 | KIT | 1 | FALSE | FALSE |
| robust_up | BP | GO:0002407 | dendritic cell chemotaxis | 1/1235 | 11/10880 | 0.734462785009254 | 0.999997914989212 | 0.999997914989212 | C1QBP | 1 | FALSE | FALSE |
| robust_up | BP | GO:0002730 | regulation of dendritic cell cytokine production | 1/1235 | 11/10880 | 0.734462785009254 | 0.999997914989212 | 0.999997914989212 | KIT | 1 | FALSE | FALSE |
| robust_up | BP | GO:0003228 | atrial cardiac muscle tissue development | 1/1235 | 11/10880 | 0.734462785009254 | 0.999997914989212 | 0.999997914989212 | TBX5 | 1 | FALSE | FALSE |
| robust_up | BP | GO:0006167 | AMP biosynthetic process | 1/1235 | 11/10880 | 0.734462785009254 | 0.999997914989212 | 0.999997914989212 | HPRT1 | 1 | FALSE | FALSE |
| robust_up | BP | GO:0006213 | pyrimidine nucleoside metabolic process | 1/1235 | 11/10880 | 0.734462785009254 | 0.999997914989212 | 0.999997914989212 | TYMP | 1 | FALSE | FALSE |
| robust_up | BP | GO:0006369 | termination of RNA polymerase II transcription | 1/1235 | 11/10880 | 0.734462785009254 | 0.999997914989212 | 0.999997914989212 | TTF2 | 1 | FALSE | FALSE |
| robust_up | BP | GO:0006883 | intracellular sodium ion homeostasis | 1/1235 | 11/10880 | 0.734462785009254 | 0.999997914989212 | 0.999997914989212 | ATP1A3 | 1 | FALSE | FALSE |
| robust_up | BP | GO:0007100 | mitotic centrosome separation | 1/1235 | 11/10880 | 0.734462785009254 | 0.999997914989212 | 0.999997914989212 | NSFL1C | 1 | FALSE | FALSE |
| robust_up | BP | GO:0007158 | neuron cell-cell adhesion | 1/1235 | 11/10880 | 0.734462785009254 | 0.999997914989212 | 0.999997914989212 | ASTN2 | 1 | FALSE | FALSE |
| robust_up | BP | GO:0009086 | methionine biosynthetic process | 1/1235 | 11/10880 | 0.734462785009254 | 0.999997914989212 | 0.999997914989212 | MTAP | 1 | FALSE | FALSE |
| robust_up | BP | GO:0009174 | pyrimidine ribonucleoside monophosphate biosynthetic | 1/1235 | 11/10880 | 0.734462785009254 | 0.999997914989212 | 0.999997914989212 | DHODH | 1 | FALSE | FALSE |
| robust_up | BP | GO:0009209 | pyrimidine ribonucleoside triphosphate biosynthetic pro | 1/1235 | 11/10880 | 0.734462785009254 | 0.999997914989212 | 0.999997914989212 | NME5 | 1 | FALSE | FALSE |
| robust_up | BP | GO:0010612 | regulation of cardiac muscle adaptation | 1/1235 | 11/10880 | 0.734462785009254 | 0.999997914989212 | 0.999997914989212 | APLN | 1 | FALSE | FALSE |
| robust_up | BP | GO:0010633 | negative regulation of epithelial cell migration | 1/1235 | 11/10880 | 0.734462785009254 | 0.999997914989212 | 0.999997914989212 | EVL | 1 | FALSE | FALSE |
| robust_up | BP | GO:0010831 | positive regulation of myotube differentiation | 1/1235 | 11/10880 | 0.734462785009254 | 0.999997914989212 | 0.999997914989212 | CYP26B1 | 1 | FALSE | FALSE |
| robust_up | BP | GO:0010988 | regulation of low-density lipoprotein particle clearance | 1/1235 | 11/10880 | 0.734462785009254 | 0.999997914989212 | 0.999997914989212 | CNPY2 | 1 | FALSE | FALSE |
| robust_up | BP | GO:0015732 | prostaglandin transport | 1/1235 | 11/10880 | 0.734462785009254 | 0.999997914989212 | 0.999997914989212 | SLCO2B1 | 1 | FALSE | FALSE |
| robust_up | BP | GO:0019370 | leukotriene biosynthetic process | 1/1235 | 11/10880 | 0.734462785009254 | 0.999997914989212 | 0.999997914989212 | MGST3 | 1 | FALSE | FALSE |
| robust_up | BP | GO:0023035 | CD40 signaling pathway | 1/1235 | 11/10880 | 0.734462785009254 | 0.999997914989212 | 0.999997914989212 | TRAF2 | 1 | FALSE | FALSE |
| robust_up | BP | GO:0030049 | muscle filament sliding | 1/1235 | 11/10880 | 0.734462785009254 | 0.999997914989212 | 0.999997914989212 | TNNI3 | 1 | FALSE | FALSE |
| robust_up | BP | GO:0030903 | notochord development | 1/1235 | 11/10880 | 0.734462785009254 | 0.999997914989212 | 0.999997914989212 | PPP1R35 | 1 | FALSE | FALSE |
| robust_up | BP | GO:0030948 | negative regulation of vascular endothelial growth facto | 1/1235 | 11/10880 | 0.734462785009254 | 0.999997914989212 | 0.999997914989212 | PDCD6 | 1 | FALSE | FALSE |
| robust_up | BP | GO:0031048 | regulatory ncRNA-mediated heterochromatin formation | 1/1235 | 11/10880 | 0.734462785009254 | 0.999997914989212 | 0.999997914989212 | MAEL | 1 | FALSE | FALSE |
| robust_up | BP | GO:0031272 | regulation of pseudopodium assembly | 1/1235 | 11/10880 | 0.734462785009254 | 0.999997914989212 | 0.999997914989212 | KIT | 1 | FALSE | FALSE |
| robust_up | BP | GO:0031274 | positive regulation of pseudopodium assembly | 1/1235 | 11/10880 | 0.734462785009254 | 0.999997914989212 | 0.999997914989212 | KIT | 1 | FALSE | FALSE |
| robust_up | BP | GO:0031290 | retinal ganglion cell axon guidance | 1/1235 | 11/10880 | 0.734462785009254 | 0.999997914989212 | 0.999997914989212 | EPHA7 | 1 | FALSE | FALSE |
| robust_up | BP | GO:0032352 | positive regulation of hormone metabolic process | 1/1235 | 11/10880 | 0.734462785009254 | 0.999997914989212 | 0.999997914989212 | HPN | 1 | FALSE | FALSE |
| robust_up | BP | GO:0032486 | Rap protein signal transduction | 1/1235 | 11/10880 | 0.734462785009254 | 0.999997914989212 | 0.999997914989212 | PLK2 | 1 | FALSE | FALSE |
| robust_up | BP | GO:0034086 | maintenance of sister chromatid cohesion | 1/1235 | 11/10880 | 0.734462785009254 | 0.999997914989212 | 0.999997914989212 | NAA10 | 1 | FALSE | FALSE |
| robust_up | BP | GO:0034088 | maintenance of mitotic sister chromatid cohesion | 1/1235 | 11/10880 | 0.734462785009254 | 0.999997914989212 | 0.999997914989212 | NAA10 | 1 | FALSE | FALSE |

| set | ONTOLOGY | ID | Description | GeneRatio | BgRatio | pvalue | p.adjust | qvalue | geneID | Count | contains_NPPA | contains_NPPB |
|---|---|---|---|---|---|---|---|---|---|---|---|---|
| robust_up | BP | GO:0034114 | regulation of heterotypic cell-cell adhesion | 1/1235 | 11/10880 | 0.734462785009254 | 0.999997914989212 | 0.999997914989212 | APOA1 | 1 | FALSE | FALSE |
| robust_up | BP | GO:0034309 | primary alcohol biosynthetic process | 1/1235 | 11/10880 | 0.734462785009254 | 0.999997914989212 | 0.999997914989212 | CLCN2 | 1 | FALSE | FALSE |
| robust_up | BP | GO:0034350 | regulation of glial cell apoptotic process | 1/1235 | 11/10880 | 0.734462785009254 | 0.999997914989212 | 0.999997914989212 | TRAF2 | 1 | FALSE | FALSE |
| robust_up | BP | GO:0035461 | vitamin transmembrane transport | 1/1235 | 11/10880 | 0.734462785009254 | 0.999997914989212 | 0.999997914989212 | SLC23A2 | 1 | FALSE | FALSE |
| robust_up | BP | GO:0036151 | phosphatidylcholine acyl-chain remodeling | 1/1235 | 11/10880 | 0.734462785009254 | 0.999997914989212 | 0.999997914989212 | MBOAT7 | 1 | FALSE | FALSE |
| robust_up | BP | GO:0040019 | positive regulation of embryonic development | 1/1235 | 11/10880 | 0.734462785009254 | 0.999997914989212 | 0.999997914989212 | TENM4 | 1 | FALSE | FALSE |
| robust_up | BP | GO:0042104 | positive regulation of activated T cell proliferation | 1/1235 | 11/10880 | 0.734462785009254 | 0.999997914989212 | 0.999997914989212 | GPAM | 1 | FALSE | FALSE |
| robust_up | BP | GO:0042573 | retinoic acid metabolic process | 1/1235 | 11/10880 | 0.734462785009254 | 0.999997914989212 | 0.999997914989212 | CYP26B1 | 1 | FALSE | FALSE |
| robust_up | BP | GO:0043455 | regulation of secondary metabolic process | 1/1235 | 11/10880 | 0.734462785009254 | 0.999997914989212 | 0.999997914989212 | TYRP1 | 1 | FALSE | FALSE |
| robust_up | BP | GO:0043558 | regulation of translational initiation in response to stress | 1/1235 | 11/10880 | 0.734462785009254 | 0.999997914989212 | 0.999997914989212 | IMPACT | 1 | FALSE | FALSE |
| robust_up | BP | GO:0045050 | protein insertion into ER membrane by stop-transfer | 1/1235 | 11/10880 | 0.734462785009254 | 0.999997914989212 | 0.999997914989212 | EMC2 | 1 | FALSE | FALSE |
| robust_up | BP | GO:0045064 | T-helper 2 cell differentiation | 1/1235 | 11/10880 | 0.734462785009254 | 0.999997914989212 | 0.999997914989212 | MEN1 | 1 | FALSE | FALSE |
| robust_up | BP | GO:0045606 | positive regulation of epidermal cell differentiation | 1/1235 | 11/10880 | 0.734462785009254 | 0.999997914989212 | 0.999997914989212 | SFRP4 | 1 | FALSE | FALSE |
| robust_up | BP | GO:0046641 | positive regulation of alpha-beta T cell proliferation | 1/1235 | 11/10880 | 0.734462785009254 | 0.999997914989212 | 0.999997914989212 | PTPRC | 1 | FALSE | FALSE |
| robust_up | BP | GO:0046851 | negative regulation of bone remodeling | 1/1235 | 11/10880 | 0.734462785009254 | 0.999997914989212 | 0.999997914989212 | INPP5D | 1 | FALSE | FALSE |
| robust_up | BP | GO:0048021 | regulation of melanin biosynthetic process | 1/1235 | 11/10880 | 0.734462785009254 | 0.999997914989212 | 0.999997914989212 | TYRP1 | 1 | FALSE | FALSE |
| robust_up | BP | GO:0048643 | positive regulation of skeletal muscle tissue developmen | 1/1235 | 11/10880 | 0.734462785009254 | 0.999997914989212 | 0.999997914989212 | MEF2C | 1 | FALSE | FALSE |
| robust_up | BP | GO:0050746 | regulation of lipoprotein metabolic process | 1/1235 | 11/10880 | 0.734462785009254 | 0.999997914989212 | 0.999997914989212 | RABL3 | 1 | FALSE | FALSE |
| robust_up | BP | GO:0050802 | circadian sleep/wake cycle, sleep | 1/1235 | 11/10880 | 0.734462785009254 | 0.999997914989212 | 0.999997914989212 | PTGDS | 1 | FALSE | FALSE |
| robust_up | BP | GO:0051036 | regulation of endosome size | 1/1235 | 11/10880 | 0.734462785009254 | 0.999997914989212 | 0.999997914989212 | BORCS7 | 1 | FALSE | FALSE |
| robust_up | BP | GO:0051341 | regulation of oxidoreductase activity | 1/1235 | 11/10880 | 0.734462785009254 | 0.999997914989212 | 0.999997914989212 | ESR1 | 1 | FALSE | FALSE |
| robust_up | BP | GO:0051446 | positive regulation of meiotic cell cycle | 1/1235 | 11/10880 | 0.734462785009254 | 0.999997914989212 | 0.999997914989212 | CDC25A | 1 | FALSE | FALSE |
| robust_up | BP | GO:0051590 | positive regulation of neurotransmitter transport | 1/1235 | 11/10880 | 0.734462785009254 | 0.999997914989212 | 0.999997914989212 | SNCA | 1 | FALSE | FALSE |
| robust_up | BP | GO:0055081 | monoatomic anion homeostasis | 1/1235 | 11/10880 | 0.734462785009254 | 0.999997914989212 | 0.999997914989212 | SLC12A9 | 1 | FALSE | FALSE |
| robust_up | BP | GO:0060088 | auditory receptor cell stereocilium organization | 1/1235 | 11/10880 | 0.734462785009254 | 0.999997914989212 | 0.999997914989212 | SOD1 | 1 | FALSE | FALSE |
| robust_up | BP | GO:0060099 | regulation of phagocytosis, engulfment | 1/1235 | 11/10880 | 0.734462785009254 | 0.999997914989212 | 0.999997914989212 | ITGA2 | 1 | FALSE | FALSE |
| robust_up | BP | GO:0060100 | positive regulation of phagocytosis, engulfment | 1/1235 | 11/10880 | 0.734462785009254 | 0.999997914989212 | 0.999997914989212 | ITGA2 | 1 | FALSE | FALSE |
| robust_up | BP | GO:0060148 | positive regulation of post-transcriptional gene silencing | 1/1235 | 11/10880 | 0.734462785009254 | 0.999997914989212 | 0.999997914989212 | TRUB1 | 1 | FALSE | FALSE |
| robust_up | BP | GO:0060628 | regulation of ER to Golgi vesicle-mediated transport | 1/1235 | 11/10880 | 0.734462785009254 | 0.999997914989212 | 0.999997914989212 | SORL1 | 1 | FALSE | FALSE |
| robust_up | BP | GO:0070673 | response to interleukin-18 | 1/1235 | 11/10880 | 0.734462785009254 | 0.999997914989212 | 0.999997914989212 | CASP1 | 1 | FALSE | FALSE |
| robust_up | BP | GO:0071233 | cellular response to L-leucine | 1/1235 | 11/10880 | 0.734462785009254 | 0.999997914989212 | 0.999997914989212 | SESN2 | 1 | FALSE | FALSE |
| robust_up | BP | GO:0072176 | nephric duct development | 1/1235 | 11/10880 | 0.734462785009254 | 0.999997914989212 | 0.999997914989212 | EPHA7 | 1 | FALSE | FALSE |
| robust_up | BP | GO:0072189 | ureter development | 1/1235 | 11/10880 | 0.734462785009254 | 0.999997914989212 | 0.999997914989212 | NPHP3 | 1 | FALSE | FALSE |
| robust_up | BP | GO:0090085 | regulation of protein deubiquitination | 1/1235 | 11/10880 | 0.734462785009254 | 0.999997914989212 | 0.999997914989212 | DNAJB2 | 1 | FALSE | FALSE |
| robust_up | BP | GO:0090336 | positive regulation of brown fat cell differentiation | 1/1235 | 11/10880 | 0.734462785009254 | 0.999997914989212 | 0.999997914989212 | NAPEPLD | 1 | FALSE | FALSE |
| robust_up | BP | GO:0090385 | phagosome-lysosome fusion | 1/1235 | 11/10880 | 0.734462785009254 | 0.999997914989212 | 0.999997914989212 | VIPAS39 | 1 | FALSE | FALSE |
| robust_up | BP | GO:0090399 | replicative senescence | 1/1235 | 11/10880 | 0.734462785009254 | 0.999997914989212 | 0.999997914989212 | MME | 1 | FALSE | FALSE |
| robust_up | BP | GO:0090656 | t-circle formation | 1/1235 | 11/10880 | 0.734462785009254 | 0.999997914989212 | 0.999997914989212 | SLX4 | 1 | FALSE | FALSE |
| robust_up | BP | GO:0090737 | telomere maintenance via telomere trimming | 1/1235 | 11/10880 | 0.734462785009254 | 0.999997914989212 | 0.999997914989212 | SLX4 | 1 | FALSE | FALSE |
| robust_up | BP | GO:0097084 | vascular associated smooth muscle cell development | 1/1235 | 11/10880 | 0.734462785009254 | 0.999997914989212 | 0.999997914989212 | EFEMP2 | 1 | FALSE | FALSE |
| robust_up | BP | GO:0098712 | L-glutamate import across plasma membrane | 1/1235 | 11/10880 | 0.734462785009254 | 0.999997914989212 | 0.999997914989212 | GRM1 | 1 | FALSE | FALSE |
| robust_up | BP | GO:0098792 | xenophagy | 1/1235 | 11/10880 | 0.734462785009254 | 0.999997914989212 | 0.999997914989212 | NOD1 | 1 | FALSE | FALSE |
| robust_up | BP | GO:0098856 | intestinal lipid absorption | 1/1235 | 11/10880 | 0.734462785009254 | 0.999997914989212 | 0.999997914989212 | APOA1 | 1 | FALSE | FALSE |
| robust_up | BP | GO:0098974 | postsynaptic actin cytoskeleton organization | 1/1235 | 11/10880 | 0.734462785009254 | 0.999997914989212 | 0.999997914989212 | SRCIN1 | 1 | FALSE | FALSE |
| robust_up | BP | GO:0180012 | co-transcriptional RNA 3'-end processing, cleavage and | 1/1235 | 11/10880 | 0.734462785009254 | 0.999997914989212 | 0.999997914989212 | CSTF3 | 1 | FALSE | FALSE |
| robust_up | BP | GO:1900370 | positive regulation of post-transcriptional gene silencin | 1/1235 | 11/10880 | 0.734462785009254 | 0.999997914989212 | 0.999997914989212 | TRUB1 | 1 | FALSE | FALSE |
| robust_up | BP | GO:1900376 | regulation of secondary metabolite biosynthetic process | 1/1235 | 11/10880 | 0.734462785009254 | 0.999997914989212 | 0.999997914989212 | TYRP1 | 1 | FALSE | FALSE |
| robust_up | BP | GO:1900864 | mitochondrial RNA modification | 1/1235 | 11/10880 | 0.734462785009254 | 0.999997914989212 | 0.999997914989212 | GTPBP3 | 1 | FALSE | FALSE |
| robust_up | BP | GO:1901857 | positive regulation of cellular respiration | 1/1235 | 11/10880 | 0.734462785009254 | 0.999997914989212 | 0.999997914989212 | OAS1 | 1 | FALSE | FALSE |
| robust_up | BP | GO:1901970 | positive regulation of mitotic sister chromatid separatio | 1/1235 | 11/10880 | 0.734462785009254 | 0.999997914989212 | 0.999997914989212 | CDC23 | 1 | FALSE | FALSE |
| robust_up | BP | GO:1903019 | negative regulation of glycoprotein metabolic process | 1/1235 | 11/10880 | 0.734462785009254 | 0.999997914989212 | 0.999997914989212 | ITM2C | 1 | FALSE | FALSE |
| robust_up | BP | GO:1903242 | regulation of cardiac muscle hypertrophy in response to | 1/1235 | 11/10880 | 0.734462785009254 | 0.999997914989212 | 0.999997914989212 | APLN | 1 | FALSE | FALSE |
| robust_up | BP | GO:1903441 | protein localization to ciliary membrane | 1/1235 | 11/10880 | 0.734462785009254 | 0.999997914989212 | 0.999997914989212 | IFT80 | 1 | FALSE | FALSE |
| robust_up | BP | GO:1903978 | regulation of microglial cell activation | 1/1235 | 11/10880 | 0.734462785009254 | 0.999997914989212 | 0.999997914989212 | PTPRC | 1 | FALSE | FALSE |
| robust_up | BP | GO:1905089 | regulation of type 2 mitophagy | 1/1235 | 11/10880 | 0.734462785009254 | 0.999997914989212 | 0.999997914989212 | TOMM7 | 1 | FALSE | FALSE |
| robust_up | BP | GO:1905153 | regulation of membrane invagination | 1/1235 | 11/10880 | 0.734462785009254 | 0.999997914989212 | 0.999997914989212 | ITGA2 | 1 | FALSE | FALSE |
| robust_up | BP | GO:1905155 | positive regulation of membrane invagination | 1/1235 | 11/10880 | 0.734462785009254 | 0.999997914989212 | 0.999997914989212 | ITGA2 | 1 | FALSE | FALSE |
| robust_up | BP | GO:1905809 | negative regulation of synapse organization | 1/1235 | 11/10880 | 0.734462785009254 | 0.999997914989212 | 0.999997914989212 | EPHA7 | 1 | FALSE | FALSE |
| robust_up | BP | GO:2000009 | negative regulation of protein localization to cell surface | 1/1235 | 11/10880 | 0.734462785009254 | 0.999997914989212 | 0.999997914989212 | ASTN2 | 1 | FALSE | FALSE |
| robust_up | BP | GO:2000197 | regulation of ribonucleoprotein complex localization | 1/1235 | 11/10880 | 0.734462785009254 | 0.999997914989212 | 0.999997914989212 | RBM10 | 1 | FALSE | FALSE |
| robust_up | BP | GO:2000637 | positive regulation of miRNA-mediated gene silencing | 1/1235 | 11/10880 | 0.734462785009254 | 0.999997914989212 | 0.999997914989212 | TRUB1 | 1 | FALSE | FALSE |
| robust_up | BP | GO:2000774 | positive regulation of cellular senescence | 1/1235 | 11/10880 | 0.734462785009254 | 0.999997914989212 | 0.999997914989212 | B2M | 1 | FALSE | FALSE |

| set | ONTOLOGY | ID | Description | GeneRatio | BgRatio | pvalue | p.adjust | qvalue | geneID | Count | contains_NPPA | contains_NPPB |
|---|---|---|---|---|---|---|---|---|---|---|---|---|
| robust_up | BP | GO:2001138 | regulation of phospholipid transport | 1/1235 | 11/10880 | 0.734462785009254 | 0.999997914989212 | 0.999997914989212 | APOA1 | 1 | FALSE | FALSE |
| robust_up | BP | GO:2001140 | positive regulation of phospholipid transport | 1/1235 | 11/10880 | 0.734462785009254 | 0.999997914989212 | 0.999997914989212 | APOA1 | 1 | FALSE | FALSE |
| robust_up | BP | GO:0061326 | renal tubule development | 6/1235 | 63/10880 | 0.734778324052855 | 0.999997914989212 | 0.999997914989212 | TTC8/MAGED1/IRX3/FGF1/C1orf54/MEF2C | 6 | FALSE | FALSE |
| robust_up | BP | GO:0001706 | endoderm formation | 4/1235 | 43/10880 | 0.735026410478795 | 0.999997914989212 | 0.999997914989212 | ITGA4/COL7A1/MMP15/INHBA | 4 | FALSE | FALSE |
| robust_up | BP | GO:0001881 | receptor recycling | 4/1235 | 43/10880 | 0.735026410478795 | 0.999997914989212 | 0.999997914989212 | SORL1/PEX1/PEX12/SNCA | 4 | FALSE | FALSE |
| robust_up | BP | GO:0021879 | forebrain neuron differentiation | 4/1235 | 43/10880 | 0.735026410478795 | 0.999997914989212 | 0.999997914989212 | HPRT1/B2M/INHBA/UQCRQ | 4 | FALSE | FALSE |
| robust_up | BP | GO:0031102 | neuron projection regeneration | 4/1235 | 43/10880 | 0.735026410478795 | 0.999997914989212 | 0.999997914989212 | THY1/GFAP/PTN/NREP | 4 | FALSE | FALSE |
| robust_up | BP | GO:0032890 | regulation of organic acid transport | 4/1235 | 43/10880 | 0.735026410478795 | 0.999997914989212 | 0.999997914989212 | RGS2/RGS4/SLC43A2/SNCA | 4 | FALSE | FALSE |
| robust_up | BP | GO:0034332 | adherens junction organization | 4/1235 | 43/10880 | 0.735026410478795 | 0.999997914989212 | 0.999997914989212 | JAM3/CDH24/PLEKHA7/SPECC1L | 4 | FALSE | FALSE |
| robust_up | BP | GO:0051310 | metaphase chromosome alignment | 7/1235 | 73/10880 | 0.736817324122624 | 0.999997914989212 | 0.999997914989212 | SKA2/EML4/KIF22/CDC23/RAB24/BOD1/CCNB1 | 7 | FALSE | FALSE |
| robust_up | BP | GO:1902106 | negative regulation of leukocyte differentiation | 7/1235 | 73/10880 | 0.736817324122624 | 0.999997914989212 | 0.999997914989212 | HMGB3/INPP5D/LRRC17/MDK/INHBA/CD74/LGALS1 | 7 | FALSE | FALSE |
| robust_up | BP | GO:2000736 | regulation of stem cell differentiation | 7/1235 | 73/10880 | 0.736817324122624 | 0.999997914989212 | 0.999997914989212 | OCIAD1/SMYD5/FZD1/MTA3/PTN/MTA1/TBX5 | 7 | FALSE | FALSE |
| robust_up | BP | GO:0042180 | ketone metabolic process | 15/1235 | 150/10880 | 0.737567103332342 | 0.999997914989212 | 0.999997914989212 | TYSND1/FMO4/CLCN2/CYP11A1/SIRT4/RTN4IP1/INHBA | 15 | FALSE | FALSE |
| robust_up | BP | GO:0007611 | learning or memory | 17/1235 | 169/10880 | 0.738272905514626 | 0.999997914989212 | 0.999997914989212 | BRSK1/VDAC3/MME/GATM/CHST10/PRKAR2B/ATXN1/N | 17 | FALSE | FALSE |
| robust_up | BP | GO:0009132 | nucleoside diphosphate metabolic process | 11/1235 | 112/10880 | 0.739182763611822 | 0.999997914989212 | 0.999997914989212 | CMPK2/XPO4/PFKL/DLG2/GUK1/GAPDH/UCHL1/IER3/D | 11 | FALSE | FALSE |
| robust_up | BP | GO:0000423 | mitophagy | 8/1235 | 83/10880 | 0.739548583535226 | 0.999997914989212 | 0.999997914989212 | GABARAPL2/USP30/FUNDC1/ATG4C/RBX1/OMA1/TOM | 8 | FALSE | FALSE |
| robust_up | BP | GO:0009408 | response to heat | 8/1235 | 83/10880 | 0.739548583535226 | 0.999997914989212 | 0.999997914989212 | SCN2B/HSPB1/SUMO1/NOS1/PDCD6/SOD1/FGF1/TP53I | 8 | FALSE | FALSE |
| robust_up | BP | GO:0006515 | protein quality control for misfolded or incompletely sy | 3/1235 | 33/10880 | 0.739999958322894 | 0.999997914989212 | 0.999997914989212 | PEX12/AKIRIN2/OMA1 | 3 | FALSE | FALSE |
| robust_up | BP | GO:0006584 | catecholamine metabolic process | 3/1235 | 33/10880 | 0.739999958322894 | 0.999997914989212 | 0.999997914989212 | HPRT1/HAND2/SNCA | 3 | FALSE | FALSE |
| robust_up | BP | GO:0009712 | catechol-containing compound metabolic process | 3/1235 | 33/10880 | 0.739999958322894 | 0.999997914989212 | 0.999997914989212 | HPRT1/HAND2/SNCA | 3 | FALSE | FALSE |
| robust_up | BP | GO:0032205 | negative regulation of telomere maintenance | 3/1235 | 33/10880 | 0.739999958322894 | 0.999997914989212 | 0.999997914989212 | PARP3/SLX4/DCP2 | 3 | FALSE | FALSE |
| robust_up | BP | GO:0043516 | regulation of DNA damage response, signal transduction | 3/1235 | 33/10880 | 0.739999958322894 | 0.999997914989212 | 0.999997914989212 | PSMD10/CD74/ZNHIT1 | 3 | FALSE | FALSE |
| robust_up | BP | GO:0046825 | regulation of protein export from nucleus | 3/1235 | 33/10880 | 0.739999958322894 | 0.999997914989212 | 0.999997914989212 | XPO4/SIRT7/HDAC3 | 3 | FALSE | FALSE |
| robust_up | BP | GO:1902229 | regulation of intrinsic apoptotic signaling pathway in | 3/1235 | 33/10880 | 0.739999958322894 | 0.999997914989212 | 0.999997914989212 | CLU/RAD9A/CD74 | 3 | FALSE | FALSE |
| robust_up | BP | GO:1903018 | regulation of glycoprotein metabolic process | 3/1235 | 33/10880 | 0.739999958322894 | 0.999997914989212 | 0.999997914989212 | NECAB3/ITM2C/NECAB1 | 3 | FALSE | FALSE |
| robust_up | BP | GO:1901987 | regulation of cell cycle phase transition | 34/1235 | 328/10880 | 0.741281566382051 | 0.999997914989212 | 0.999997914989212 | CCND1/BRSK1/FBXO4/RPS27L/PRMT2/PKIA/DACT1/MA[illegible] | 34 | FALSE | FALSE |
| robust_up | BP | GO:0045732 | positive regulation of protein catabolic process | 18/1235 | 179/10880 | 0.74311092321444 | 0.999997914989212 | 0.999997914989212 | SORL1/ZNF268/ASB5/ADAM8/SUMO1/DACT1/RHBDD3/ | 18 | FALSE | FALSE |
| robust_up | BP | GO:0051963 | regulation of synapse assembly | 12/1235 | 122/10880 | 0.743361316221928 | 0.999997914989212 | 0.999997914989212 | COLQ/LIN7B/IL1RAP/FZD1/EPHA7/SLITRK6/ARHGAP33 | 12 | FALSE | FALSE |
| robust_up | BP | GO:0050890 | cognition | 20/1235 | 198/10880 | 0.744420866726225 | 0.999997914989212 | 0.999997914989212 | BRSK1/TTC8/VDAC3/MME/GATM/CHST10/PRKAR2B/TU | 20 | FALSE | FALSE |
| robust_up | BP | GO:0043414 | macromolecule methylation | 10/1235 | 103/10880 | 0.746126615389636 | 0.999997914989212 | 0.999997914989212 | PRMT2/METTL18/GTPBP3/ZCCHC4/TFB1M/SPOUT1/PR | 10 | FALSE | FALSE |
| robust_up | BP | GO:1903169 | regulation of calcium ion transmembrane transport | 10/1235 | 103/10880 | 0.746126615389636 | 0.999997914989212 | 0.999997914989212 | BAX/NPPA/THY1/CXCL9/SUMO1/NOS1/TOR2A/BAK1/SN | 10 | TRUE | FALSE |
| robust_up | BP | GO:1904950 | negative regulation of establishment of protein localizat | 10/1235 | 103/10880 | 0.746126615389636 | 0.999997914989212 | 0.999997914989212 | MDFIC/VSNL1/LYPLAL1/PKIA/SUMO1/PFKL/HDAC3/SIR | 10 | FALSE | FALSE |
| robust_up | BP | GO:0030178 | negative regulation of Wnt signaling pathway | 13/1235 | 132/10880 | 0.747531978185937 | 0.999997914989212 | 0.999997914989212 | NPPA/DACT3/DACT1/SFRP4/FZD1/MDK/CXXC4/CBY1/R[illegible] | 13 | TRUE | FALSE |
| robust_up | BP | GO:0003281 | ventricular septum development | 6/1235 | 64/10880 | 0.748675706107095 | 0.999997914989212 | 0.999997914989212 | PRDM1/FZD1/FZD2/DAND5/MDM4/TBX5 | 6 | FALSE | FALSE |
| robust_up | BP | GO:0050772 | positive regulation of axonogenesis | 6/1235 | 64/10880 | 0.748675706107095 | 0.999997914989212 | 0.999997914989212 | SEMA5A/MAP6/PLXNC1/PAK1/METRN/TRAK1 | 6 | FALSE | FALSE |
| robust_up | BP | GO:1901992 | positive regulation of mitotic cell cycle phase transition | 6/1235 | 64/10880 | 0.748675706107095 | 0.999997914989212 | 0.999997914989212 | CCND1/CDC25A/CCND2/CDC23/MTA3/CCNB1 | 6 | FALSE | FALSE |
| robust_up | BP | GO:1904262 | negative regulation of TORC1 signaling | 6/1235 | 64/10880 | 0.748675706107095 | 0.999997914989212 | 0.999997914989212 | PRKACB/SESN2/PRMT1/RBX1/USP4/UBE2D1 | 6 | FALSE | FALSE |
| robust_up | BP | GO:0010611 | regulation of cardiac muscle hypertrophy | 5/1235 | 54/10880 | 0.748974368548401 | 0.999997914989212 | 0.999997914989212 | RGS2/APLN/RGS4/PAK1/HAND2 | 5 | FALSE | FALSE |
| robust_up | BP | GO:0030500 | regulation of bone mineralization | 5/1235 | 54/10880 | 0.748974368548401 | 0.999997914989212 | 0.999997914989212 | ISG15/ATRAID/ACVR2A/PTN/MEF2C | 5 | FALSE | FALSE |
| robust_up | BP | GO:0032418 | lysosome localization | 5/1235 | 54/10880 | 0.748974368548401 | 0.999997914989212 | 0.999997914989212 | MAP6/BORCS7/PTGDS/KIT/TFEB | 5 | FALSE | FALSE |
| robust_up | BP | GO:0038066 | p38MAPK cascade | 5/1235 | 54/10880 | 0.748974368548401 | 0.999997914989212 | 0.999997914989212 | ULK4/GADD45A/PRMT1/RBX1/HAND2 | 5 | FALSE | FALSE |
| robust_up | BP | GO:0051149 | positive regulation of muscle cell differentiation | 5/1235 | 54/10880 | 0.748974368548401 | 0.999997914989212 | 0.999997914989212 | MYOCD/EFEMP2/MEF2C/CYP26B1/KIT | 5 | FALSE | FALSE |
| robust_up | BP | GO:0097006 | regulation of plasma lipoprotein particle levels | 5/1235 | 54/10880 | 0.748974368548401 | 0.999997914989212 | 0.999997914989212 | PRKACB/APOA1/FECH/CNPY2/LMF1 | 5 | FALSE | FALSE |
| robust_up | BP | GO:0008360 | regulation of cell shape | 11/1235 | 113/10880 | 0.749706863812653 | 0.999997914989212 | 0.999997914989212 | HPN/GAS2/RHOBTB1/PLXNC1/FGD1/FMNL1/FMNL3/AR | 11 | FALSE | FALSE |
| robust_up | BP | GO:0030177 | positive regulation of Wnt signaling pathway | 11/1235 | 113/10880 | 0.749706863812653 | 0.999997914989212 | 0.999997914989212 | SEMA5A/CRBN/TMEM9/DACT1/SFRP4/NLE1/RUVBL1/W | 11 | FALSE | FALSE |
| robust_up | BP | GO:0043087 | regulation of GTPase activity | 11/1235 | 113/10880 | 0.749706863812653 | 0.999997914989212 | 0.999997914989212 | CCDC125/THY1/PIP5K1A/RAPGEF6/FGD1/STMN1/SOD1 | 11 | FALSE | FALSE |
| robust_up | BP | GO:0032963 | collagen metabolic process | 7/1235 | 74/10880 | 0.749738198983901 | 0.999997914989212 | 0.999997914989212 | CBX8/VIPAS39/P3H3/MMP15/INHBA/ITGA2/PCOLCE | 7 | FALSE | FALSE |
| robust_up | BP | GO:0046545 | development of primary female sexual characteristics | 7/1235 | 74/10880 | 0.749738198983901 | 0.999997914989212 | 0.999997914989212 | BAX/GAS2/ESR1/SOD1/GNRH1/INHBA/KIT | 7 | FALSE | FALSE |
| robust_up | BP | GO:0030111 | regulation of Wnt signaling pathway | 26/1235 | 255/10880 | 0.750217053096476 | 0.999997914989212 | 0.999997914989212 | SEMA5A/MDFIC/NPPA/CRBN/TMEM9/DACT3/DACT1/SF | 26 | TRUE | FALSE |
| robust_up | BP | GO:0043085 | positive regulation of catalytic activity | 23/1235 | 227/10880 | 0.75078503974637 | 0.999997914989212 | 0.999997914989212 | CCDC125/UNC119/THY1/ARRDC3/PABPN1/RFC4/PIP5K1 | 23 | FALSE | FALSE |
| robust_up | BP | GO:0042176 | regulation of protein catabolic process | 32/1235 | 311/10880 | 0.751069560705995 | 0.999997914989212 | 0.999997914989212 | ODC1/SORL1/ZNF268/GFAP/ASB5/ADAM8/GABARAPL2/ | 32 | FALSE | FALSE |
| robust_up | BP | GO:0002831 | regulation of response to biotic stimulus | 44/1235 | 422/10880 | 0.751461072417564 | 0.999997914989212 | 0.999997914989212 | NLRX1/PCBP2/SPN/ISG15/ADAM8/LYPLAL1/INPP5D/AT | 44 | FALSE | FALSE |
| robust_up | BP | GO:0051653 | spindle localization | 4/1235 | 44/10880 | 0.751582813609084 | 0.999997914989212 | 0.999997914989212 | SKA2/MAD2L1/HDAC3/NSFL1C | 4 | FALSE | FALSE |
| robust_up | BP | GO:0071470 | cellular response to osmotic stress | 4/1235 | 44/10880 | 0.751582813609084 | 0.999997914989212 | 0.999997914989212 | TRPV3/CLCN2/CASP1/ARHGEF2 | 4 | FALSE | FALSE |
| robust_up | BP | GO:0090497 | mesenchymal cell migration | 4/1235 | 44/10880 | 0.751582813609084 | 0.999997914989212 | 0.999997914989212 | SEMA5A/SEMA5B/HAND2/SEMA6C | 4 | FALSE | FALSE |
| robust_up | BP | GO:0009205 | purine ribonucleoside triphosphate metabolic process | 20/1235 | 199/10880 | 0.752377909098566 | 0.999997914989212 | 0.999997914989212 | NDUFB8/NDUFV3/NMNAT1/XPO4/PFKL/NDUFB5/GAPD[illegible] | 20 | FALSE | FALSE |
| robust_up | BP | GO:0002758 | innate immune response-activating signaling pathway | 25/1235 | 246/10880 | 0.752692402068124 | 0.999997914989212 | 0.999997914989212 | NLRX1/PCBP2/LYPLAL1/ATAT1/RNF170/OAS3/OAS1/DD[illegible] | 25 | FALSE | FALSE |
| robust_up | BP | GO:0002695 | negative regulation of leukocyte activation | 12/1235 | 123/10880 | 0.753378201305799 | 0.999997914989212 | 0.999997914989212 | HMGB3/SPN/PARP3/INPP5D/RHBDD3/PTPRC/TSPAN32/ | 12 | FALSE | FALSE |
| robust_up | BP | GO:0048771 | tissue remodeling | 12/1235 | 123/10880 | 0.753378201305799 | 0.999997914989212 | 0.999997914989212 | NCDN/BAX/EXT1/ADAM8/INPP5D/MDK/NOL3/PTN/HAN | 12 | FALSE | FALSE |
| robust_up | BP | GO:0001709 | cell fate determination | 2/1235 | 23/10880 | 0.753404744721537 | 0.999997914989212 | 0.999997914989212 | MEF2C/CYP26B1 | 2 | FALSE | FALSE |
| robust_up | BP | GO:0002067 | glandular epithelial cell differentiation | 2/1235 | 23/10880 | 0.753404744721537 | 0.999997914989212 | 0.999997914989212 | EXT1/CLCN2 | 2 | FALSE | FALSE |
| robust_up | BP | GO:0006613 | cotranslational protein targeting to membrane | 2/1235 | 23/10880 | 0.753404744721537 | 0.999997914989212 | 0.999997914989212 | SEC61A2/TRAM1L1 | 2 | FALSE | FALSE |

| set | ONTOLOGY | ID | Description | GeneRatio | BgRatio | pvalue | p.adjust | qvalue | geneID | Count | contains_NPPA | contains_NPPB |
|---|---|---|---|---|---|---|---|---|---|---|---|---|
| robust_up | BP | GO:0014850 | response to muscle activity | 2/1235 | 23/10880 | 0.753404744721537 | 0.999997914989212 | 0.999997914989212 | SRD5A1/ITGA2 | 2 | FALSE | FALSE |
| robust_up | BP | GO:0014912 | negative regulation of smooth muscle cell migration | 2/1235 | 23/10880 | 0.753404744721537 | 0.999997914989212 | 0.999997914989212 | MYOCD/MEF2C | 2 | FALSE | FALSE |
| robust_up | BP | GO:0023019 | signal transduction involved in regulation of gene expres | 2/1235 | 23/10880 | 0.753404744721537 | 0.999997914989212 | 0.999997914989212 | DAND5/TRAF2 | 2 | FALSE | FALSE |
| robust_up | BP | GO:0032212 | positive regulation of telomere maintenance via telomer | 2/1235 | 23/10880 | 0.753404744721537 | 0.999997914989212 | 0.999997914989212 | FBXO4/HNRNPD | 2 | FALSE | FALSE |
| robust_up | BP | GO:0032715 | negative regulation of interleukin-6 production | 2/1235 | 23/10880 | 0.753404744721537 | 0.999997914989212 | 0.999997914989212 | NLRX1/INPP5D | 2 | FALSE | FALSE |
| robust_up | BP | GO:0032743 | positive regulation of interleukin-2 production | 2/1235 | 23/10880 | 0.753404744721537 | 0.999997914989212 | 0.999997914989212 | PTPRC/TRAF2 | 2 | FALSE | FALSE |
| robust_up | BP | GO:0035640 | exploration behavior | 2/1235 | 23/10880 | 0.753404744721537 | 0.999997914989212 | 0.999997914989212 | CRBN/PENK | 2 | FALSE | FALSE |
| robust_up | BP | GO:0045671 | negative regulation of osteoclast differentiation | 2/1235 | 23/10880 | 0.753404744721537 | 0.999997914989212 | 0.999997914989212 | INPP5D/LRRC17 | 2 | FALSE | FALSE |
| robust_up | BP | GO:0046688 | response to copper ion | 2/1235 | 23/10880 | 0.753404744721537 | 0.999997914989212 | 0.999997914989212 | SOD1/SNCA | 2 | FALSE | FALSE |
| robust_up | BP | GO:0048247 | lymphocyte chemotaxis | 2/1235 | 23/10880 | 0.753404744721537 | 0.999997914989212 | 0.999997914989212 | ADAM8/HSD3B7 | 2 | FALSE | FALSE |
| robust_up | BP | GO:0050832 | defense response to fungus | 2/1235 | 23/10880 | 0.753404744721537 | 0.999997914989212 | 0.999997914989212 | GAPDH/POMC | 2 | FALSE | FALSE |
| robust_up | BP | GO:0051491 | positive regulation of filopodium assembly | 2/1235 | 23/10880 | 0.753404744721537 | 0.999997914989212 | 0.999997914989212 | FSCN1/AGRN | 2 | FALSE | FALSE |
| robust_up | BP | GO:0060964 | regulation of miRNA-mediated gene silencing | 2/1235 | 23/10880 | 0.753404744721537 | 0.999997914989212 | 0.999997914989212 | TRUB1/MAEL | 2 | FALSE | FALSE |
| robust_up | BP | GO:0071295 | cellular response to vitamin | 2/1235 | 23/10880 | 0.753404744721537 | 0.999997914989212 | 0.999997914989212 | GDAP1/PENK | 2 | FALSE | FALSE |
| robust_up | BP | GO:0097421 | liver regeneration | 2/1235 | 23/10880 | 0.753404744721537 | 0.999997914989212 | 0.999997914989212 | CCND1/SLC22A4 | 2 | FALSE | FALSE |
| robust_up | BP | GO:0099623 | regulation of cardiac muscle cell membrane repolarizati | 2/1235 | 23/10880 | 0.753404744721537 | 0.999997914989212 | 0.999997914989212 | NPPA/NOS1 | 2 | TRUE | FALSE |
| robust_up | BP | GO:1904376 | negative regulation of protein localization to cell periphe | 2/1235 | 23/10880 | 0.753404744721537 | 0.999997914989212 | 0.999997914989212 | GBP1/LYPLAL1 | 2 | FALSE | FALSE |
| robust_up | BP | GO:0007612 | learning | 9/1235 | 94/10880 | 0.754097098557479 | 0.999997914989212 | 0.999997914989212 | BRSK1/VDAC3/CHST10/PRKAR2B/ATXN1/PTN/IFT20/KI | 9 | FALSE | FALSE |
| robust_up | BP | GO:0045931 | positive regulation of mitotic cell cycle | 9/1235 | 94/10880 | 0.754097098557479 | 0.999997914989212 | 0.999997914989212 | CCND1/SMOC2/CDC25A/CCND2/CDC23/MTA3/SHB/LG | 9 | FALSE | FALSE |
| robust_up | BP | GO:0051384 | response to glucocorticoid | 9/1235 | 94/10880 | 0.754097098557479 | 0.999997914989212 | 0.999997914989212 | CCND1/FECH/MDK/HDAC3/PTGDS/NR3C1/CASP9/SRD5 | 9 | FALSE | FALSE |
| robust_up | BP | GO:1903531 | negative regulation of secretion by cell | 9/1235 | 94/10880 | 0.754097098557479 | 0.999997914989212 | 0.999997914989212 | VSNL1/PFKL/SLC30A1/SIRT4/CRY2/INHBA/PSMD9/RSAD | 9 | FALSE | FALSE |
| robust_up | BP | GO:0090596 | sensory organ morphogenesis | 17/1235 | 171/10880 | 0.755463046393914 | 0.999997914989212 | 0.999997914989212 | BAX/IRX5/BBS10/THY1/TTC8/HPN/BLOC1S5/PRDM1/H | 17 | FALSE | FALSE |
| robust_up | BP | GO:0051321 | meiotic cell cycle | 15/1235 | 152/10880 | 0.755764920557254 | 0.999997914989212 | 0.999997914989212 | SKA2/KATNAL2/MYBL1/RPA1/CDC25A/AGO4/SIRT7/CD | 15 | FALSE | FALSE |
| robust_up | BP | GO:0003206 | cardiac chamber morphogenesis | 10/1235 | 104/10880 | 0.756902472075187 | 0.999997914989212 | 0.999997914989212 | MYL2/TNNI3/TNNI1/FZD1/MKS1/FZD2/HAND2/PTCD2/[illegible] | 10 | FALSE | FALSE |
| robust_up | BP | GO:0051048 | negative regulation of secretion | 10/1235 | 104/10880 | 0.756902472075187 | 0.999997914989212 | 0.999997914989212 | VSNL1/PFKL/SLC30A1/SIRT4/CRY2/INHBA/PSMD9/RSAD | 10 | FALSE | FALSE |
| robust_up | BP | GO:0002833 | positive regulation of response to biotic stimulus | 32/1235 | 312/10880 | 0.757408565089689 | 0.999997914989212 | 0.999997914989212 | NLRX1/PCBP2/ADAM8/LYPLAL1/ATAT1/RNF170/NLRC5/ | 32 | FALSE | FALSE |
| robust_up | BP | GO:0010817 | regulation of hormone levels | 32/1235 | 312/10880 | 0.757408565089689 | 0.999997914989212 | 0.999997914989212 | HSD17B12/DDO/VSNL1/DYNLL1/NR0B2/HPN/MME/CHS | 32 | FALSE | FALSE |
| robust_up | BP | GO:0008542 | visual learning | 3/1235 | 34/10880 | 0.758451051241356 | 0.999997914989212 | 0.999997914989212 | ATXN1/IFT20/KIT | 3 | FALSE | FALSE |
| robust_up | BP | GO:0010719 | negative regulation of epithelial to mesenchymal transit | 3/1235 | 34/10880 | 0.758451051241356 | 0.999997914989212 | 0.999997914989212 | HPN/DACT3/TBX5 | 3 | FALSE | FALSE |
| robust_up | BP | GO:0034331 | cell junction maintenance | 3/1235 | 34/10880 | 0.758451051241356 | 0.999997914989212 | 0.999997914989212 | PLEKHA7/CHCHD10/BSN | 3 | FALSE | FALSE |
| robust_up | BP | GO:0035315 | hair cell differentiation | 3/1235 | 34/10880 | 0.758451051241356 | 0.999997914989212 | 0.999997914989212 | SOD1/SLITRK6/ELMOD3 | 3 | FALSE | FALSE |
| robust_up | BP | GO:0043457 | regulation of cellular respiration | 3/1235 | 34/10880 | 0.758451051241356 | 0.999997914989212 | 0.999997914989212 | OAS1/UQCC2/SNCA | 3 | FALSE | FALSE |
| robust_up | BP | GO:0045839 | negative regulation of mitotic nuclear division | 3/1235 | 34/10880 | 0.758451051241356 | 0.999997914989212 | 0.999997914989212 | TOM1L2/MAD2L1/CCNB1 | 3 | FALSE | FALSE |
| robust_up | BP | GO:0048538 | thymus development | 3/1235 | 34/10880 | 0.758451051241356 | 0.999997914989212 | 0.999997914989212 | SOD1/COA5/HAND2 | 3 | FALSE | FALSE |
| robust_up | BP | GO:0051926 | negative regulation of calcium ion transport | 3/1235 | 34/10880 | 0.758451051241356 | 0.999997914989212 | 0.999997914989212 | NOS1/SLC30A1/BIN1 | 3 | FALSE | FALSE |
| robust_up | BP | GO:0060236 | regulation of mitotic spindle organization | 3/1235 | 34/10880 | 0.758451051241356 | 0.999997914989212 | 0.999997914989212 | PARP3/RAE1/CCSAP | 3 | FALSE | FALSE |
| robust_up | BP | GO:0071870 | cellular response to catecholamine stimulus | 3/1235 | 34/10880 | 0.758451051241356 | 0.999997914989212 | 0.999997914989212 | APLP1/GNA14/RGS4 | 3 | FALSE | FALSE |
| robust_up | BP | GO:1901976 | regulation of cell cycle checkpoint | 3/1235 | 34/10880 | 0.758451051241356 | 0.999997914989212 | 0.999997914989212 | FBXO4/MAD2L1/CCNB1 | 3 | FALSE | FALSE |
| robust_up | BP | GO:0048284 | organelle fusion | 14/1235 | 143/10880 | 0.760823437243395 | 0.999997914989212 | 0.999997914989212 | BAX/VIPAS39/USP30/GDAP1/KIAA0319L/FUNDC1/VPS8/ | 14 | FALSE | FALSE |
| robust_up | BP | GO:0061462 | protein localization to lysosome | 6/1235 | 65/10880 | 0.762037876576856 | 0.999997914989212 | 0.999997914989212 | SORL1/NAGPA/CLU/GGA3/PRMT1/LAMTOR4 | 6 | FALSE | FALSE |
| robust_up | BP | GO:0014812 | muscle cell migration | 7/1235 | 75/10880 | 0.762201256431803 | 0.999997914989212 | 0.999997914989212 | MYOCD/SORL1/PAK1/MDK/MEF2C/DOCK7/ITGA2 | 7 | FALSE | FALSE |
| robust_up | BP | GO:0035023 | regulation of Rho protein signal transduction | 7/1235 | 75/10880 | 0.762201256431803 | 0.999997914989212 | 0.999997914989212 | CCDC125/APOA1/STMN1/ARHGEF2/DOCK10/DOCK7/KC | 7 | FALSE | FALSE |
| robust_up | BP | GO:0006997 | nucleus organization | 12/1235 | 124/10880 | 0.763128182077394 | 0.999997914989212 | 0.999997914989212 | VRK1/SUMO1/TMEM170A/CDC25A/REEP4/GOLM1/NU[illegible] | 12 | FALSE | FALSE |
| robust_up | BP | GO:0006400 | tRNA modification | 8/1235 | 85/10880 | 0.763343792242536 | 0.999997914989212 | 0.999997914989212 | SEPSECS/TRUB1/DUS2/GTPBP3/DUS4L/ADAT2/TRMT10 | 8 | FALSE | FALSE |
| robust_up | BP | GO:0006405 | RNA export from nucleus | 8/1235 | 85/10880 | 0.763343792242536 | 0.999997914989212 | 0.999997914989212 | PABPN1/DDX39B/CHTOP/GLE1/KHDRBS1/RAE1/SEM1/D | 8 | FALSE | FALSE |
| robust_up | BP | GO:0050000 | chromosome localization | 8/1235 | 85/10880 | 0.763343792242536 | 0.999997914989212 | 0.999997914989212 | SKA2/EML4/IFFO1/KIF22/CDC23/RAB24/BOD1/CCNB1 | 8 | FALSE | FALSE |
| robust_up | BP | GO:0000288 | nuclear-transcribed mRNA catabolic process, deadenyla | 5/1235 | 55/10880 | 0.763411802656445 | 0.999997914989212 | 0.999997914989212 | HNRNPD/CNOT3/POLR2G/CPEB3/DCP2 | 5 | FALSE | FALSE |
| robust_up | BP | GO:0002090 | regulation of receptor internalization | 5/1235 | 55/10880 | 0.763411802656445 | 0.999997914989212 | 0.999997914989212 | NCDN/APLN/SFRP4/ANKRD13D/UBQLN2 | 5 | FALSE | FALSE |
| robust_up | BP | GO:0007586 | digestion | 5/1235 | 55/10880 | 0.763411802656445 | 0.999997914989212 | 0.999997914989212 | APOA1/EPB41/TYMP/MDK/SLC26A6 | 5 | FALSE | FALSE |
| robust_up | BP | GO:0014743 | regulation of muscle hypertrophy | 5/1235 | 55/10880 | 0.763411802656445 | 0.999997914989212 | 0.999997914989212 | RGS2/APLN/RGS4/PAK1/HAND2 | 5 | FALSE | FALSE |
| robust_up | BP | GO:0032968 | positive regulation of transcription elongation by RNA p | 5/1235 | 55/10880 | 0.763411802656445 | 0.999997914989212 | 0.999997914989212 | MED11/MED18/MED22/MED31/MED30 | 5 | FALSE | FALSE |
| robust_up | BP | GO:0070527 | platelet aggregation | 5/1235 | 55/10880 | 0.763411802656445 | 0.999997914989212 | 0.999997914989212 | TSPAN9/HSPB1/TSPAN32/BLOC1S4/FIBP | 5 | FALSE | FALSE |
| robust_up | BP | GO:0150076 | neuroinflammatory response | 5/1235 | 55/10880 | 0.763411802656445 | 0.999997914989212 | 0.999997914989212 | PTPRC/CLU/IFNGR2/NR3C1/SNCA | 5 | FALSE | FALSE |
| robust_up | BP | GO:1990849 | vacuolar localization | 5/1235 | 55/10880 | 0.763411802656445 | 0.999997914989212 | 0.999997914989212 | MAP6/BORCS7/PTGDS/KIT/TFEB | 5 | FALSE | FALSE |
| robust_up | BP | GO:0015711 | organic anion transport | 26/1235 | 257/10880 | 0.764036884235953 | 0.999997914989212 | 0.999997914989212 | SFXN5/PLEKHA8P1/RGS2/GRM1/SLC16A9/GFAP/SLC6A1 | 26 | FALSE | FALSE |
| robust_up | BP | GO:0003012 | muscle system process | 35/1235 | 341/10880 | 0.76420945502387 | 0.999997914989212 | 0.999997914989212 | SCN2B/MYOCD/RGS2/CAMK2B/NPPA/MYL2/PABPN1/B[illegible] | 35 | TRUE | FALSE |
| robust_up | BP | GO:0001574 | ganglioside biosynthetic process | 1/1235 | 12/10880 | 0.764634692315682 | 0.999997914989212 | 0.999997914989212 | B4GALNT1 | 1 | FALSE | FALSE |
| robust_up | BP | GO:0001768 | establishment of T cell polarity | 1/1235 | 12/10880 | 0.764634692315682 | 0.999997914989212 | 0.999997914989212 | CYP26B1 | 1 | FALSE | FALSE |
| robust_up | BP | GO:0001921 | positive regulation of receptor recycling | 1/1235 | 12/10880 | 0.764634692315682 | 0.999997914989212 | 0.999997914989212 | SNCA | 1 | FALSE | FALSE |
| robust_up | BP | GO:0001963 | synaptic transmission, dopaminergic | 1/1235 | 12/10880 | 0.764634692315682 | 0.999997914989212 | 0.999997914989212 | SNCA | 1 | FALSE | FALSE |
| robust_up | BP | GO:0002327 | immature B cell differentiation | 1/1235 | 12/10880 | 0.764634692315682 | 0.999997914989212 | 0.999997914989212 | KIT | 1 | FALSE | FALSE |
| robust_up | BP | GO:0002717 | positive regulation of natural killer cell mediated immun | 1/1235 | 12/10880 | 0.764634692315682 | 0.999997914989212 | 0.999997914989212 | KLRD1 | 1 | FALSE | FALSE |

| set | ONTOLOGY | ID | Description | GeneRatio | BgRatio | pvalue | p.adjust | qvalue | geneID | Count | contains_NPPA | contains_NPPB |
|---|---|---|---|---|---|---|---|---|---|---|---|---|
| robust_up | BP | GO:0002903 | negative regulation of B cell apoptotic process | 1/1235 | 12/10880 | 0.764634692315682 | 0.999997914989212 | 0.999997914989212 | CD74 | 1 | FALSE | FALSE |
| robust_up | BP | GO:0002921 | negative regulation of humoral immune response | 1/1235 | 12/10880 | 0.764634692315682 | 0.999997914989212 | 0.999997914989212 | CLU | 1 | FALSE | FALSE |
| robust_up | BP | GO:0003214 | cardiac left ventricle morphogenesis | 1/1235 | 12/10880 | 0.764634692315682 | 0.999997914989212 | 0.999997914989212 | TBX5 | 1 | FALSE | FALSE |
| robust_up | BP | GO:0006071 | glycerol metabolic process | 1/1235 | 12/10880 | 0.764634692315682 | 0.999997914989212 | 0.999997914989212 | TKFC | 1 | FALSE | FALSE |
| robust_up | BP | GO:0006388 | tRNA splicing, via endonucleolytic cleavage and ligation | 1/1235 | 12/10880 | 0.764634692315682 | 0.999997914989212 | 0.999997914989212 | TSEN15 | 1 | FALSE | FALSE |
| robust_up | BP | GO:0006855 | xenobiotic transmembrane transport | 1/1235 | 12/10880 | 0.764634692315682 | 0.999997914989212 | 0.999997914989212 | ATRAID | 1 | FALSE | FALSE |
| robust_up | BP | GO:0007096 | regulation of exit from mitosis | 1/1235 | 12/10880 | 0.764634692315682 | 0.999997914989212 | 0.999997914989212 | CDC23 | 1 | FALSE | FALSE |
| robust_up | BP | GO:0007141 | male meiosis I | 1/1235 | 12/10880 | 0.764634692315682 | 0.999997914989212 | 0.999997914989212 | MYBL1 | 1 | FALSE | FALSE |
| robust_up | BP | GO:0022410 | circadian sleep/wake cycle process | 1/1235 | 12/10880 | 0.764634692315682 | 0.999997914989212 | 0.999997914989212 | PTGDS | 1 | FALSE | FALSE |
| robust_up | BP | GO:0030174 | regulation of DNA-templated DNA replication initiation | 1/1235 | 12/10880 | 0.764634692315682 | 0.999997914989212 | 0.999997914989212 | MCM6 | 1 | FALSE | FALSE |
| robust_up | BP | GO:0030431 | sleep | 1/1235 | 12/10880 | 0.764634692315682 | 0.999997914989212 | 0.999997914989212 | PTGDS | 1 | FALSE | FALSE |
| robust_up | BP | GO:0032616 | interleukin-13 production | 1/1235 | 12/10880 | 0.764634692315682 | 0.999997914989212 | 0.999997914989212 | IL1RAP | 1 | FALSE | FALSE |
| robust_up | BP | GO:0032656 | regulation of interleukin-13 production | 1/1235 | 12/10880 | 0.764634692315682 | 0.999997914989212 | 0.999997914989212 | IL1RAP | 1 | FALSE | FALSE |
| robust_up | BP | GO:0032753 | positive regulation of interleukin-4 production | 1/1235 | 12/10880 | 0.764634692315682 | 0.999997914989212 | 0.999997914989212 | IL1RAP | 1 | FALSE | FALSE |
| robust_up | BP | GO:0033275 | actin-myosin filament sliding | 1/1235 | 12/10880 | 0.764634692315682 | 0.999997914989212 | 0.999997914989212 | TNNI3 | 1 | FALSE | FALSE |
| robust_up | BP | GO:0033623 | regulation of integrin activation | 1/1235 | 12/10880 | 0.764634692315682 | 0.999997914989212 | 0.999997914989212 | JAM3 | 1 | FALSE | FALSE |
| robust_up | BP | GO:0034454 | microtubule anchoring at centrosome | 1/1235 | 12/10880 | 0.764634692315682 | 0.999997914989212 | 0.999997914989212 | CEP19 | 1 | FALSE | FALSE |
| robust_up | BP | GO:0035627 | ceramide transport | 1/1235 | 12/10880 | 0.764634692315682 | 0.999997914989212 | 0.999997914989212 | PLEKHA8P1 | 1 | FALSE | FALSE |
| robust_up | BP | GO:0035729 | cellular response to hepatocyte growth factor stimulus | 1/1235 | 12/10880 | 0.764634692315682 | 0.999997914989212 | 0.999997914989212 | LGMN | 1 | FALSE | FALSE |
| robust_up | BP | GO:0042159 | lipoprotein catabolic process | 1/1235 | 12/10880 | 0.764634692315682 | 0.999997914989212 | 0.999997914989212 | ABHD10 | 1 | FALSE | FALSE |
| robust_up | BP | GO:0043011 | myeloid dendritic cell differentiation | 1/1235 | 12/10880 | 0.764634692315682 | 0.999997914989212 | 0.999997914989212 | ITGB6 | 1 | FALSE | FALSE |
| robust_up | BP | GO:0043031 | negative regulation of macrophage activation | 1/1235 | 12/10880 | 0.764634692315682 | 0.999997914989212 | 0.999997914989212 | PTPRC | 1 | FALSE | FALSE |
| robust_up | BP | GO:0043392 | negative regulation of DNA binding | 1/1235 | 12/10880 | 0.764634692315682 | 0.999997914989212 | 0.999997914989212 | SUMO1 | 1 | FALSE | FALSE |
| robust_up | BP | GO:0044320 | cellular response to leptin stimulus | 1/1235 | 12/10880 | 0.764634692315682 | 0.999997914989212 | 0.999997914989212 | BBS2 | 1 | FALSE | FALSE |
| robust_up | BP | GO:0045109 | intermediate filament organization | 1/1235 | 12/10880 | 0.764634692315682 | 0.999997914989212 | 0.999997914989212 | GFAP | 1 | FALSE | FALSE |
| robust_up | BP | GO:0045217 | cell-cell junction maintenance | 1/1235 | 12/10880 | 0.764634692315682 | 0.999997914989212 | 0.999997914989212 | PLEKHA7 | 1 | FALSE | FALSE |
| robust_up | BP | GO:0045579 | positive regulation of B cell differentiation | 1/1235 | 12/10880 | 0.764634692315682 | 0.999997914989212 | 0.999997914989212 | INPP5D | 1 | FALSE | FALSE |
| robust_up | BP | GO:0045822 | negative regulation of heart contraction | 1/1235 | 12/10880 | 0.764634692315682 | 0.999997914989212 | 0.999997914989212 | BIN1 | 1 | FALSE | FALSE |
| robust_up | BP | GO:0045954 | positive regulation of natural killer cell mediated cytotox | 1/1235 | 12/10880 | 0.764634692315682 | 0.999997914989212 | 0.999997914989212 | KLRD1 | 1 | FALSE | FALSE |
| robust_up | BP | GO:0046036 | CTP metabolic process | 1/1235 | 12/10880 | 0.764634692315682 | 0.999997914989212 | 0.999997914989212 | NME5 | 1 | FALSE | FALSE |
| robust_up | BP | GO:0046068 | cGMP metabolic process | 1/1235 | 12/10880 | 0.764634692315682 | 0.999997914989212 | 0.999997914989212 | NPPA | 1 | TRUE | FALSE |
| robust_up | BP | GO:0051044 | positive regulation of membrane protein ectodomain pro | 1/1235 | 12/10880 | 0.764634692315682 | 0.999997914989212 | 0.999997914989212 | ADAM8 | 1 | FALSE | FALSE |
| robust_up | BP | GO:0051382 | kinetochore assembly | 1/1235 | 12/10880 | 0.764634692315682 | 0.999997914989212 | 0.999997914989212 | POGZ | 1 | FALSE | FALSE |
| robust_up | BP | GO:0060026 | convergent extension | 1/1235 | 12/10880 | 0.764634692315682 | 0.999997914989212 | 0.999997914989212 | NPHP3 | 1 | FALSE | FALSE |
| robust_up | BP | GO:0061099 | negative regulation of protein tyrosine kinase activity | 1/1235 | 12/10880 | 0.764634692315682 | 0.999997914989212 | 0.999997914989212 | SRCIN1 | 1 | FALSE | FALSE |
| robust_up | BP | GO:0061307 | cardiac neural crest cell differentiation involved in hea | 1/1235 | 12/10880 | 0.764634692315682 | 0.999997914989212 | 0.999997914989212 | HAND2 | 1 | FALSE | FALSE |
| robust_up | BP | GO:0061308 | cardiac neural crest cell development involved in heart | 1/1235 | 12/10880 | 0.764634692315682 | 0.999997914989212 | 0.999997914989212 | HAND2 | 1 | FALSE | FALSE |
| robust_up | BP | GO:0061909 | autophagosome-lysosome fusion | 1/1235 | 12/10880 | 0.764634692315682 | 0.999997914989212 | 0.999997914989212 | PIP4K2B | 1 | FALSE | FALSE |
| robust_up | BP | GO:0070571 | negative regulation of neuron projection regeneration | 1/1235 | 12/10880 | 0.764634692315682 | 0.999997914989212 | 0.999997914989212 | THY1 | 1 | FALSE | FALSE |
| robust_up | BP | GO:0070885 | negative regulation of calcineurin-NFAT signaling cascad | 1/1235 | 12/10880 | 0.764634692315682 | 0.999997914989212 | 0.999997914989212 | HOMER2 | 1 | FALSE | FALSE |
| robust_up | BP | GO:0071166 | ribonucleoprotein complex localization | 1/1235 | 12/10880 | 0.764634692315682 | 0.999997914989212 | 0.999997914989212 | RBM10 | 1 | FALSE | FALSE |
| robust_up | BP | GO:0071371 | cellular response to gonadotropin stimulus | 1/1235 | 12/10880 | 0.764634692315682 | 0.999997914989212 | 0.999997914989212 | INHBA | 1 | FALSE | FALSE |
| robust_up | BP | GO:0071493 | cellular response to UV-B | 1/1235 | 12/10880 | 0.764634692315682 | 0.999997914989212 | 0.999997914989212 | MME | 1 | FALSE | FALSE |
| robust_up | BP | GO:0071880 | adenylate cyclase-activating adrenergic receptor signali | 1/1235 | 12/10880 | 0.764634692315682 | 0.999997914989212 | 0.999997914989212 | ARRDC3 | 1 | FALSE | FALSE |
| robust_up | BP | GO:0090026 | positive regulation of monocyte chemotaxis | 1/1235 | 12/10880 | 0.764634692315682 | 0.999997914989212 | 0.999997914989212 | LGMN | 1 | FALSE | FALSE |
| robust_up | BP | GO:0097254 | renal tubular secretion | 1/1235 | 12/10880 | 0.764634692315682 | 0.999997914989212 | 0.999997914989212 | ABCG2 | 1 | FALSE | FALSE |
| robust_up | BP | GO:0098911 | regulation of ventricular cardiac muscle cell action poten | 1/1235 | 12/10880 | 0.764634692315682 | 0.999997914989212 | 0.999997914989212 | BIN1 | 1 | FALSE | FALSE |
| robust_up | BP | GO:0099151 | regulation of postsynaptic density assembly | 1/1235 | 12/10880 | 0.764634692315682 | 0.999997914989212 | 0.999997914989212 | IL1RAP | 1 | FALSE | FALSE |
| robust_up | BP | GO:0099188 | postsynaptic cytoskeleton organization | 1/1235 | 12/10880 | 0.764634692315682 | 0.999997914989212 | 0.999997914989212 | SRCIN1 | 1 | FALSE | FALSE |
| robust_up | BP | GO:0106057 | negative regulation of calcineurin-mediated signaling | 1/1235 | 12/10880 | 0.764634692315682 | 0.999997914989212 | 0.999997914989212 | HOMER2 | 1 | FALSE | FALSE |
| robust_up | BP | GO:0110025 | DNA strand resection involved in replication fork proces | 1/1235 | 12/10880 | 0.764634692315682 | 0.999997914989212 | 0.999997914989212 | DYNLL1 | 1 | FALSE | FALSE |
| robust_up | BP | GO:0141212 | phospholipase C/protein kinase C signal transduction | 1/1235 | 12/10880 | 0.764634692315682 | 0.999997914989212 | 0.999997914989212 | PLCD1 | 1 | FALSE | FALSE |
| robust_up | BP | GO:1900038 | negative regulation of cellular response to hypoxia | 1/1235 | 12/10880 | 0.764634692315682 | 0.999997914989212 | 0.999997914989212 | NOL3 | 1 | FALSE | FALSE |
| robust_up | BP | GO:1900153 | positive regulation of nuclear-transcribed mRNA catabo | 1/1235 | 12/10880 | 0.764634692315682 | 0.999997914989212 | 0.999997914989212 | CPEB3 | 1 | FALSE | FALSE |
| robust_up | BP | GO:1900226 | negative regulation of NLRP3 inflammasome complex as | 1/1235 | 12/10880 | 0.764634692315682 | 0.999997914989212 | 0.999997914989212 | CARD8 | 1 | FALSE | FALSE |
| robust_up | BP | GO:1900748 | positive regulation of vascular endothelial growth factor | 1/1235 | 12/10880 | 0.764634692315682 | 0.999997914989212 | 0.999997914989212 | SMOC2 | 1 | FALSE | FALSE |
| robust_up | BP | GO:1901836 | regulation of transcription of nucleolar large rRNA by R | 1/1235 | 12/10880 | 0.764634692315682 | 0.999997914989212 | 0.999997914989212 | SIRT7 | 1 | FALSE | FALSE |
| robust_up | BP | GO:1902166 | negative regulation of intrinsic apoptotic signaling pa | 1/1235 | 12/10880 | 0.764634692315682 | 0.999997914989212 | 0.999997914989212 | CD74 | 1 | FALSE | FALSE |
| robust_up | BP | GO:1903377 | negative regulation of oxidative stress-induced neuron i | 1/1235 | 12/10880 | 0.764634692315682 | 0.999997914989212 | 0.999997914989212 | FZD1 | 1 | FALSE | FALSE |
| robust_up | BP | GO:1903428 | positive regulation of reactive oxygen species biosynthet | 1/1235 | 12/10880 | 0.764634692315682 | 0.999997914989212 | 0.999997914989212 | ZNF205 | 1 | FALSE | FALSE |
| robust_up | BP | GO:1903429 | regulation of cell maturation | 1/1235 | 12/10880 | 0.764634692315682 | 0.999997914989212 | 0.999997914989212 | SHB | 1 | FALSE | FALSE |
| robust_up | BP | GO:1903798 | regulation of miRNA processing | 1/1235 | 12/10880 | 0.764634692315682 | 0.999997914989212 | 0.999997914989212 | TRUB1 | 1 | FALSE | FALSE |

| set | ONTOLOGY | ID | Description | GeneRatio | BgRatio | pvalue | p.adjust | qvalue | geneID | Count | contains_NPPA | contains_NPPB |
|---|---|---|---|---|---|---|---|---|---|---|---|---|
| robust_up | BP | GO:1904872 | regulation of telomerase RNA localization to Cajal body | 1/1235 | 12/10880 | 0.764634692315682 | 0.999997914989212 | 0.999997914989212 | DCP2 | 1 | FALSE | FALSE |
| robust_up | BP | GO:1905671 | regulation of lysosome organization | 1/1235 | 12/10880 | 0.764634692315682 | 0.999997914989212 | 0.999997914989212 | TFEB | 1 | FALSE | FALSE |
| robust_up | BP | GO:1990253 | cellular response to leucine starvation | 1/1235 | 12/10880 | 0.764634692315682 | 0.999997914989212 | 0.999997914989212 | SESN2 | 1 | FALSE | FALSE |
| robust_up | BP | GO:0042110 | T cell activation | 38/1235 | 369/10880 | 0.765123368823973 | 0.999997914989212 | 0.999997914989212 | BAX/JAML/THY1/TNFRSF4/SPN/STAT4/TCF7/RABL3/P | 38 | FALSE | FALSE |
| robust_up | BP | GO:0006275 | regulation of DNA replication | 9/1235 | 95/10880 | 0.765132693795993 | 0.999997914989212 | 0.999997914989212 | MEAF6/DYNLL1/CDC25A/RUVBL1/ORC3/TFPT/INO80C/ | 9 | FALSE | FALSE |
| robust_up | BP | GO:0007156 | homophilic cell adhesion via plasma membrane adhesio | 9/1235 | 95/10880 | 0.765132693795993 | 0.999997914989212 | 0.999997914989212 | PCDHB14/PCDHB15/CDH24/PCDHB5/HMCN2/TRO/TEN | 9 | FALSE | FALSE |
| robust_up | BP | GO:0033674 | positive regulation of kinase activity | 9/1235 | 95/10880 | 0.765132693795993 | 0.999997914989212 | 0.999997914989212 | UNC119/PTPRC/SRCIN1/FGF1/PSMD10/PILRB/TRAF2/CI | 9 | FALSE | FALSE |
| robust_up | BP | GO:0030595 | leukocyte chemotaxis | 13/1235 | 134/10880 | 0.766409923931335 | 0.999997914989212 | 0.999997914989212 | JAM3/JAML/IL34/CXCL9/ADAM8/C1QBP/MDK/VEGFC/P | 13 | FALSE | FALSE |
| robust_up | BP | GO:0007062 | sister chromatid cohesion | 4/1235 | 45/10880 | 0.767332183574877 | 0.999997914989212 | 0.999997914989212 | KIF22/POGZ/NAA10/BOD1 | 4 | FALSE | FALSE |
| robust_up | BP | GO:0033013 | tetrapyrrole metabolic process | 4/1235 | 45/10880 | 0.767332183574877 | 0.999997914989212 | 0.999997914989212 | FECH/TMEM14C/FLVCR1/SLCO2B1 | 4 | FALSE | FALSE |
| robust_up | BP | GO:0072583 | clathrin-dependent endocytosis | 4/1235 | 45/10880 | 0.767332183574877 | 0.999997914989212 | 0.999997914989212 | UNC119/ITGA4/TNK2/UBQLN2 | 4 | FALSE | FALSE |
| robust_up | BP | GO:0098900 | regulation of action potential | 4/1235 | 45/10880 | 0.767332183574877 | 0.999997914989212 | 0.999997914989212 | SUMO1/NOS1/BIN1/CACNB3 | 4 | FALSE | FALSE |
| robust_up | BP | GO:1902475 | L-alpha-amino acid transmembrane transport | 4/1235 | 45/10880 | 0.767332183574877 | 0.999997914989212 | 0.999997914989212 | GRM1/SLC43A2/TTYH2/SLC38A6 | 4 | FALSE | FALSE |
| robust_up | BP | GO:1903317 | regulation of protein maturation | 4/1235 | 45/10880 | 0.767332183574877 | 0.999997914989212 | 0.999997914989212 | PRKACB/HPN/ADAM8/SIRT4 | 4 | FALSE | FALSE |
| robust_up | BP | GO:0051051 | negative regulation of transport | 30/1235 | 295/10880 | 0.767738253961151 | 0.999997914989212 | 0.999997914989212 | SCAMP5/MDFIC/UNC119/RGS2/VSNL1/CRBN/LYPLAL1/[illegible] | 30 | FALSE | FALSE |
| robust_up | BP | GO:0001818 | negative regulation of cytokine production | 20/1235 | 201/10880 | 0.76780880160996 | 0.999997914989212 | 0.999997914989212 | HDAC9/NLRX1/APOA1/GBP1/INPP5D/HOMER2/OAS3/X[illegible] | 20 | FALSE | FALSE |
| robust_up | BP | GO:0015931 | nucleobase-containing compound transport | 19/1235 | 192/10880 | 0.771516581102609 | 0.999997914989212 | 0.999997914989212 | NUP43/PABPN1/NUP37/RANBP17/SNUPN/DDX39B/CHT | 19 | FALSE | FALSE |
| robust_up | BP | GO:0048608 | reproductive structure development | 19/1235 | 192/10880 | 0.771516581102609 | 0.999997914989212 | 0.999997914989212 | BAX/MYOCD/IRX5/CCND1/GAS2/AGO4/WDR48/ESR1/S | 19 | FALSE | FALSE |
| robust_up | BP | GO:0051168 | nuclear export | 15/1235 | 154/10880 | 0.773106740624061 | 0.999997914989212 | 0.999997914989212 | PABPN1/RANBP17/XPO4/ATXN1/DDX39B/CHTOP/GLE1/ | 15 | FALSE | FALSE |
| robust_up | BP | GO:0001909 | leukocyte mediated cytotoxicity | 7/1235 | 76/10880 | 0.774208449275147 | 0.999997914989212 | 0.999997914989212 | HPRT1/INPP5D/PTPRC/B2M/POMC/HLA-B/KLRD1 | 7 | FALSE | FALSE |
| robust_up | BP | GO:0048709 | oligodendrocyte differentiation | 7/1235 | 76/10880 | 0.774208449275147 | 0.999997914989212 | 0.999997914989212 | IL34/TENM4/CLCN2/MDK/CLU/PTN/DUSP15 | 7 | FALSE | FALSE |
| robust_up | BP | GO:1903707 | negative regulation of hemopoiesis | 7/1235 | 76/10880 | 0.774208449275147 | 0.999997914989212 | 0.999997914989212 | HMGB3/INPP5D/LRRC17/MDK/INHBA/CD74/LGALS1 | 7 | FALSE | FALSE |
| robust_up | BP | GO:2000142 | regulation of DNA-templated transcription initiation | 7/1235 | 76/10880 | 0.774208449275147 | 0.999997914989212 | 0.999997914989212 | MED11/MED18/PAXIP1/MED22/MED31/MED30/ZNHIT1 | 7 | FALSE | FALSE |
| robust_up | BP | GO:0002313 | mature B cell differentiation involved in immune respon | 2/1235 | 24/10880 | 0.774340148734553 | 0.999997914989212 | 0.999997914989212 | DOCK10/LGALS1 | 2 | FALSE | FALSE |
| robust_up | BP | GO:0003181 | atrioventricular valve morphogenesis | 2/1235 | 24/10880 | 0.774340148734553 | 0.999997914989212 | 0.999997914989212 | MDM4/TBX5 | 2 | FALSE | FALSE |
| robust_up | BP | GO:0007131 | reciprocal meiotic recombination | 2/1235 | 24/10880 | 0.774340148734553 | 0.999997914989212 | 0.999997914989212 | MCMDC2/SLX4 | 2 | FALSE | FALSE |
| robust_up | BP | GO:0008299 | isoprenoid biosynthetic process | 2/1235 | 24/10880 | 0.774340148734553 | 0.999997914989212 | 0.999997914989212 | DPM1/DPM3 | 2 | FALSE | FALSE |
| robust_up | BP | GO:0021696 | cerebellar cortex morphogenesis | 2/1235 | 24/10880 | 0.774340148734553 | 0.999997914989212 | 0.999997914989212 | TTLL1/COQ8B | 2 | FALSE | FALSE |
| robust_up | BP | GO:0032094 | response to food | 2/1235 | 24/10880 | 0.774340148734553 | 0.999997914989212 | 0.999997914989212 | BBS2/NENF | 2 | FALSE | FALSE |
| robust_up | BP | GO:0032147 | activation of protein kinase activity | 2/1235 | 24/10880 | 0.774340148734553 | 0.999997914989212 | 0.999997914989212 | FGF1/PILRB | 2 | FALSE | FALSE |
| robust_up | BP | GO:0034643 | establishment of mitochondrion localization, microtubu | 2/1235 | 24/10880 | 0.774340148734553 | 0.999997914989212 | 0.999997914989212 | UCHL1/TRAK1 | 2 | FALSE | FALSE |
| robust_up | BP | GO:0040036 | regulation of fibroblast growth factor receptor signalin | 2/1235 | 24/10880 | 0.774340148734553 | 0.999997914989212 | 0.999997914989212 | SMOC2/APLN | 2 | FALSE | FALSE |
| robust_up | BP | GO:0042759 | long-chain fatty acid biosynthetic process | 2/1235 | 24/10880 | 0.774340148734553 | 0.999997914989212 | 0.999997914989212 | EHHADH/SCP2 | 2 | FALSE | FALSE |
| robust_up | BP | GO:0043303 | mast cell degranulation | 2/1235 | 24/10880 | 0.774340148734553 | 0.999997914989212 | 0.999997914989212 | PTGDS/KIT | 2 | FALSE | FALSE |
| robust_up | BP | GO:0043406 | positive regulation of MAP kinase activity | 2/1235 | 24/10880 | 0.774340148734553 | 0.999997914989212 | 0.999997914989212 | FGF1/TRAF2 | 2 | FALSE | FALSE |
| robust_up | BP | GO:0047497 | mitochondrion transport along microtubule | 2/1235 | 24/10880 | 0.774340148734553 | 0.999997914989212 | 0.999997914989212 | UCHL1/TRAK1 | 2 | FALSE | FALSE |
| robust_up | BP | GO:0051346 | negative regulation of hydrolase activity | 2/1235 | 24/10880 | 0.774340148734553 | 0.999997914989212 | 0.999997914989212 | GAPDH/CAMK2A | 2 | FALSE | FALSE |
| robust_up | BP | GO:0140527 | reciprocal homologous recombination | 2/1235 | 24/10880 | 0.774340148734553 | 0.999997914989212 | 0.999997914989212 | MCMDC2/SLX4 | 2 | FALSE | FALSE |
| robust_up | BP | GO:0140896 | cGAS/STING signaling pathway | 2/1235 | 24/10880 | 0.774340148734553 | 0.999997914989212 | 0.999997914989212 | PCBP2/LYPLAL1 | 2 | FALSE | FALSE |
| robust_up | BP | GO:1900368 | regulation of post-transcriptional gene silencing by reg | 2/1235 | 24/10880 | 0.774340148734553 | 0.999997914989212 | 0.999997914989212 | TRUB1/MAEL | 2 | FALSE | FALSE |
| robust_up | BP | GO:1903715 | regulation of aerobic respiration | 2/1235 | 24/10880 | 0.774340148734553 | 0.999997914989212 | 0.999997914989212 | UQCC2/SNCA | 2 | FALSE | FALSE |
| robust_up | BP | GO:1905476 | negative regulation of protein localization to membrane | 2/1235 | 24/10880 | 0.774340148734553 | 0.999997914989212 | 0.999997914989212 | GBP1/LYPLAL1 | 2 | FALSE | FALSE |
| robust_up | BP | GO:1990542 | mitochondrial transmembrane transport | 2/1235 | 24/10880 | 0.774340148734553 | 0.999997914989212 | 0.999997914989212 | SFXN5/ABCB8 | 2 | FALSE | FALSE |
| robust_up | BP | GO:2000279 | negative regulation of DNA biosynthetic process | 2/1235 | 24/10880 | 0.774340148734553 | 0.999997914989212 | 0.999997914989212 | PARP3/DCP2 | 2 | FALSE | FALSE |
| robust_up | BP | GO:0007029 | endoplasmic reticulum organization | 8/1235 | 86/10880 | 0.774642195485053 | 0.999997914989212 | 0.999997914989212 | EMC2/TMCC1/WDR83OS/TMEM170A/REEP4/BNIP1/REE | 8 | FALSE | FALSE |
| robust_up | BP | GO:0007189 | adenylate cyclase-activating G protein-coupled receptor | 8/1235 | 86/10880 | 0.774642195485053 | 0.999997914989212 | 0.999997914989212 | PRKACB/ARRDC3/CXCL9/APLP1/PRKAR2B/NOS1/POMC/ | 8 | FALSE | FALSE |
| robust_up | BP | GO:0006641 | triglyceride metabolic process | 6/1235 | 66/10880 | 0.774868566664704 | 0.999997914989212 | 0.999997914989212 | SORL1/PNPLA4/SLC22A4/LMF1/GPAM/MBOAT7 | 6 | FALSE | FALSE |
| robust_up | BP | GO:0033273 | response to vitamin | 6/1235 | 66/10880 | 0.774868566664704 | 0.999997914989212 | 0.999997914989212 | CCND1/GDAP1/PENK/SLC22A4/CYP26B1/ITGA2 | 6 | FALSE | FALSE |
| robust_up | BP | GO:0042098 | T cell proliferation | 13/1235 | 135/10880 | 0.775478250321063 | 0.999997914989212 | 0.999997914989212 | BAX/TNFRSF4/SPN/PTPRC/TSPAN32/PSMB10/CCDC88B | 13 | FALSE | FALSE |
| robust_up | BP | GO:0003279 | cardiac septum development | 9/1235 | 96/10880 | 0.775813214542742 | 0.999997914989212 | 0.999997914989212 | PRDM1/FZD1/MKS1/FZD2/DAND5/CRELD1/MDM4/TBX5 | 9 | FALSE | FALSE |
| robust_up | BP | GO:0003009 | skeletal muscle contraction | 3/1235 | 35/10880 | 0.775828481425338 | 0.999997914989212 | 0.999997914989212 | TNNI3/TNNI1/TNNT3 | 3 | FALSE | FALSE |
| robust_up | BP | GO:0006084 | acetyl-CoA metabolic process | 3/1235 | 35/10880 | 0.775828481425338 | 0.999997914989212 | 0.999997914989212 | PPCS/DLD/SIRT4 | 3 | FALSE | FALSE |
| robust_up | BP | GO:0009395 | phospholipid catabolic process | 3/1235 | 35/10880 | 0.775828481425338 | 0.999997914989212 | 0.999997914989212 | GPCPD1/NAPEPLD/ENPP2 | 3 | FALSE | FALSE |
| robust_up | BP | GO:0032924 | activin receptor signaling pathway | 3/1235 | 35/10880 | 0.775828481425338 | 0.999997914989212 | 0.999997914989212 | ACVR2A/DAND5/INHBA | 3 | FALSE | FALSE |
| robust_up | BP | GO:0071027 | nuclear RNA surveillance | 3/1235 | 35/10880 | 0.775828481425338 | 0.999997914989212 | 0.999997914989212 | INTS3/RBX1/INTS9 | 3 | FALSE | FALSE |
| robust_up | BP | GO:0086091 | regulation of heart rate by cardiac conduction | 3/1235 | 35/10880 | 0.775828481425338 | 0.999997914989212 | 0.999997914989212 | SCN2B/KCNJ3/BIN1 | 3 | FALSE | FALSE |
| robust_up | BP | GO:1900101 | regulation of endoplasmic reticulum unfolded protein r | 3/1235 | 35/10880 | 0.775828481425338 | 0.999997914989212 | 0.999997914989212 | BAX/BAK1/BBC3 | 3 | FALSE | FALSE |
| robust_up | BP | GO:1900225 | regulation of NLRP3 inflammasome complex assembly | 3/1235 | 35/10880 | 0.775828481425338 | 0.999997914989212 | 0.999997914989212 | ATAT1/KCNK13/CARD8 | 3 | FALSE | FALSE |
| robust_up | BP | GO:0051276 | chromosome organization | 41/1235 | 399/10880 | 0.777135153173566 | 0.999997914989212 | 0.999997914989212 | MZT1/SKA2/HMGB3/PARP3/FBXO4/EML4/MAD2L1/PNK | 41 | FALSE | FALSE |
| robust_up | BP | GO:0008306 | associative learning | 5/1235 | 56/10880 | 0.777212454587193 | 0.999997914989212 | 0.999997914989212 | BRSK1/ATXN1/IFT20/KIT/LGMN | 5 | FALSE | FALSE |
| robust_up | BP | GO:0034394 | protein localization to cell surface | 5/1235 | 56/10880 | 0.777212454587193 | 0.999997914989212 | 0.999997914989212 | JAM3/ASTN2/GGA3/USP4/UNC50 | 5 | FALSE | FALSE |
| robust_up | BP | GO:0042093 | T-helper cell differentiation | 5/1235 | 56/10880 | 0.777212454587193 | 0.999997914989212 | 0.999997914989212 | SPN/STAT4/SHB/MEN1/LGALS1 | 5 | FALSE | FALSE |

| set | ONTOLOGY | ID | Description | GeneRatio | BgRatio | pvalue | p.adjust | qvalue | geneID | Count | contains_NPPA | contains_NPPB |
|---|---|---|---|---|---|---|---|---|---|---|---|---|
| robust_up | BP | GO:0070059 | intrinsic apoptotic signaling pathway in response to end | 5/1235 | 56/10880 | 0.777212454587193 | 0.999997914989212 | 0.999997914989212 | BAX/BAK1/TRAF2/BBC3/ATP2A3 | 5 | FALSE | FALSE |
| robust_up | BP | GO:0048592 | eye morphogenesis | 10/1235 | 106/10880 | 0.777493939614157 | 0.999997914989212 | 0.999997914989212 | BAX/IRX5/BBS10/THY1/TTC8/PRDM1/HMGN1/KDM2B/ | 10 | FALSE | FALSE |
| robust_up | BP | GO:0048660 | regulation of smooth muscle cell proliferation | 10/1235 | 106/10880 | 0.777493939614157 | 0.999997914989212 | 0.999997914989212 | MYOCD/MNAT1/APLN/PAK1/RBM10/EFEMP2/MEF2C/S | 10 | FALSE | FALSE |
| robust_up | BP | GO:0060041 | retina development in camera-type eye | 10/1235 | 106/10880 | 0.777493939614157 | 0.999997914989212 | 0.999997914989212 | BAX/IRX5/BBS10/THY1/TTC8/PRDM1/NPHP1/CLCN2/AR | 10 | FALSE | FALSE |
| robust_up | BP | GO:0006022 | aminoglycan metabolic process | 4/1235 | 46/10880 | 0.782289360958173 | 0.999997914989212 | 0.999997914989212 | EXT1/GAL3ST3/SGSH/XYLT2 | 4 | FALSE | FALSE |
| robust_up | BP | GO:2000785 | regulation of autophagosome assembly | 4/1235 | 46/10880 | 0.782289360958173 | 0.999997914989212 | 0.999997914989212 | IFT20/PIP4K2B/UBQLN2/MOAP1 | 4 | FALSE | FALSE |
| robust_up | BP | GO:0002764 | immune response-regulating signaling pathway | 41/1235 | 400/10880 | 0.782425871086312 | 0.999997914989212 | 0.999997914989212 | NLRX1/BAX/PCBP2/THY1/KLHL6/GBP1/LYPLAL1/INPP5 | 41 | FALSE | FALSE |
| robust_up | BP | GO:0000723 | telomere maintenance | 13/1235 | 136/10880 | 0.78429935883307 | 0.999997914989212 | 0.999997914989212 | PARP3/FBXO4/PNKP/RPA1/HMBOX1/HNRNPD/RUVBL1/ | 13 | FALSE | FALSE |
| robust_up | BP | GO:0051260 | protein homooligomerization | 13/1235 | 136/10880 | 0.78429935883307 | 0.999997914989212 | 0.999997914989212 | HPRT1/EVL/KCTD6/KCNA4/KCTD17/B2M/KCTD5/CBY1/[illegible] | 13 | FALSE | FALSE |
| robust_up | BP | GO:0006638 | neutral lipid metabolic process | 8/1235 | 87/10880 | 0.785543583326657 | 0.999997914989212 | 0.999997914989212 | SORL1/DGKE/PNPLA4/SLC22A4/LMF1/GPAM/SNCA/MB | 8 | FALSE | FALSE |
| robust_up | BP | GO:0045860 | positive regulation of protein kinase activity | 8/1235 | 87/10880 | 0.785543583326657 | 0.999997914989212 | 0.999997914989212 | UNC119/PTPRC/SRCIN1/FGF1/PSMD10/PILRB/TRAF2/CI | 8 | FALSE | FALSE |
| robust_up | BP | GO:0046632 | alpha-beta T cell differentiation | 8/1235 | 87/10880 | 0.785543583326657 | 0.999997914989212 | 0.999997914989212 | SPN/STAT4/PRDM1/SHB/MEN1/RSAD2/NKAP/LGALS1 | 8 | FALSE | FALSE |
| robust_up | BP | GO:0046887 | positive regulation of hormone secretion | 8/1235 | 87/10880 | 0.785543583326657 | 0.999997914989212 | 0.999997914989212 | VSNL1/DYNLL1/NR0B2/APLN/GPR27/INHBA/PSMD9/TM | 8 | FALSE | FALSE |
| robust_up | BP | GO:0072526 | pyridine-containing compound catabolic process | 8/1235 | 87/10880 | 0.785543583326657 | 0.999997914989212 | 0.999997914989212 | XPO4/PFKL/GAPDH/UCHL1/IER3/MFSD8/QPRT/SARM1 | 8 | FALSE | FALSE |
| robust_up | BP | GO:0001938 | positive regulation of endothelial cell proliferation | 7/1235 | 77/10880 | 0.785763094087595 | 0.999997914989212 | 0.999997914989212 | SEMA5A/ITGA4/APLN/PDCD6/MDK/F3/HMGB2 | 7 | FALSE | FALSE |
| robust_up | BP | GO:0021549 | cerebellum development | 7/1235 | 77/10880 | 0.785763094087595 | 0.999997914989212 | 0.999997914989212 | TTLL1/HNRNPD/PAK1/MDK/SEZ6L/COQ8B/UQCRQ | 7 | FALSE | FALSE |
| robust_up | BP | GO:0098773 | skin epidermis development | 7/1235 | 77/10880 | 0.785763094087595 | 0.999997914989212 | 0.999997914989212 | EXT1/STMN1/HDAC3/TMEM79/INHBA/GORAB/CYP26B1 | 7 | FALSE | FALSE |
| robust_up | BP | GO:1902117 | positive regulation of organelle assembly | 7/1235 | 77/10880 | 0.785763094087595 | 0.999997914989212 | 0.999997914989212 | KCTD17/WRAP73/FSCN1/IFT20/PIP4K2B/PPP1R35/MOA | 7 | FALSE | FALSE |
| robust_up | BP | GO:0002065 | columnar/cuboidal epithelial cell differentiation | 6/1235 | 67/10880 | 0.787173233742403 | 0.999997914989212 | 0.999997914989212 | EXT1/TTC8/PRDM1/TMEM231/CLCN2/IFT80 | 6 | FALSE | FALSE |
| robust_up | BP | GO:0050848 | regulation of calcium-mediated signaling | 6/1235 | 67/10880 | 0.787173233742403 | 0.999997914989212 | 0.999997914989212 | GBP1/HOMER2/PTPRC/CAMTA1/CIB1/CHERP | 6 | FALSE | FALSE |
| robust_up | BP | GO:0030518 | nuclear receptor-mediated steroid hormone signaling p | 11/1235 | 117/10880 | 0.788893183703323 | 0.999997914989212 | 0.999997914989212 | TRIM68/PRMT2/PMEPA1/TRIP4/ESR1/PAK1/PAQR7/CRY | 11 | FALSE | FALSE |
| robust_up | BP | GO:0043401 | steroid hormone receptor signaling pathway | 11/1235 | 117/10880 | 0.788893183703323 | 0.999997914989212 | 0.999997914989212 | TRIM68/PRMT2/PMEPA1/TRIP4/ESR1/PAK1/PAQR7/CRY | 11 | FALSE | FALSE |
| robust_up | BP | GO:0048839 | inner ear development | 11/1235 | 117/10880 | 0.788893183703323 | 0.999997914989212 | 0.999997914989212 | SLC25A27/TTC8/HPN/BLOC1S5/MKS1/SOD1/FZD2/SLITR | 11 | FALSE | FALSE |
| robust_up | BP | GO:0045165 | cell fate commitment | 15/1235 | 156/10880 | 0.789588579163797 | 0.999997914989212 | 0.999997914989212 | EXT1/MYL2/SPN/PRDM1/TENM4/MTA3/FZD7/MEF2C/[illegible] | 15 | FALSE | FALSE |
| robust_up | BP | GO:0120032 | regulation of plasma membrane bounded cell projection | 15/1235 | 156/10880 | 0.789588579163797 | 0.999997914989212 | 0.999997914989212 | LIMK2/RAPGEF6/DYNC2LI1/EVL/KIF24/KCTD17/ODF2L/ | 15 | FALSE | FALSE |
| robust_up | BP | GO:0060070 | canonical Wnt signaling pathway | 24/1235 | 242/10880 | 0.789627186615406 | 0.999997914989212 | 0.999997914989212 | SEMA5A/EXT1/NPPA/TCF7/TMEM9/DACT3/DACT1/SFR[illegible] | 24 | TRUE | FALSE |
| robust_up | BP | GO:0055074 | calcium ion homeostasis | 20/1235 | 204/10880 | 0.789737505053081 | 0.999997914989212 | 0.999997914989212 | BAX/GRM1/SLC25A27/THY1/CXCL9/TNNI3/PTPRC/GHIT | 20 | FALSE | FALSE |
| robust_up | BP | GO:0002218 | activation of innate immune response | 26/1235 | 261/10880 | 0.79016826639702 | 0.999997914989212 | 0.999997914989212 | NLRX1/PCBP2/LYPLAL1/ATAT1/RNF170/OAS3/OAS1/DDX | 26 | FALSE | FALSE |
| robust_up | BP | GO:0002287 | alpha-beta T cell activation involved in immune respons | 5/1235 | 57/10880 | 0.790385804157452 | 0.999997914989212 | 0.999997914989212 | SPN/STAT4/SHB/MEN1/LGALS1 | 5 | FALSE | FALSE |
| robust_up | BP | GO:0002293 | alpha-beta T cell differentiation involved in immune res | 5/1235 | 57/10880 | 0.790385804157452 | 0.999997914989212 | 0.999997914989212 | SPN/STAT4/SHB/MEN1/LGALS1 | 5 | FALSE | FALSE |
| robust_up | BP | GO:0002294 | CD4-positive, alpha-beta T cell differentiation involved | 5/1235 | 57/10880 | 0.790385804157452 | 0.999997914989212 | 0.999997914989212 | SPN/STAT4/SHB/MEN1/LGALS1 | 5 | FALSE | FALSE |
| robust_up | BP | GO:0006513 | protein monoubiquitination | 5/1235 | 57/10880 | 0.790385804157452 | 0.999997914989212 | 0.999997914989212 | KLHL12/WDR48/PEX12/PDCD6/RBX1 | 5 | FALSE | FALSE |
| robust_up | BP | GO:0043954 | cellular component maintenance | 5/1235 | 57/10880 | 0.790385804157452 | 0.999997914989212 | 0.999997914989212 | MYOCD/PLEKHA7/CHCHD10/BSN/ELMOD3 | 5 | FALSE | FALSE |
| robust_up | BP | GO:0044088 | regulation of vacuole organization | 5/1235 | 57/10880 | 0.790385804157452 | 0.999997914989212 | 0.999997914989212 | IFT20/PIP4K2B/UBQLN2/MOAP1/TFEB | 5 | FALSE | FALSE |
| robust_up | BP | GO:0045921 | positive regulation of exocytosis | 5/1235 | 57/10880 | 0.790385804157452 | 0.999997914989212 | 0.999997914989212 | SCAMP5/CADPS/VSNL1/RAB2B/SNCA | 5 | FALSE | FALSE |
| robust_up | BP | GO:0048524 | positive regulation of viral process | 5/1235 | 57/10880 | 0.790385804157452 | 0.999997914989212 | 0.999997914989212 | MDFIC/PPIE/IFIT1/CD74/LGALS1 | 5 | FALSE | FALSE |
| robust_up | BP | GO:0050886 | endocrine process | 5/1235 | 57/10880 | 0.790385804157452 | 0.999997914989212 | 0.999997914989212 | MME/APLN/POMC/CRY2/INHBA | 5 | FALSE | FALSE |
| robust_up | BP | GO:0060612 | adipose tissue development | 5/1235 | 57/10880 | 0.790385804157452 | 0.999997914989212 | 0.999997914989212 | SORL1/ARRDC3/NMNAT1/DYRK1B/PAXIP1 | 5 | FALSE | FALSE |
| robust_up | BP | GO:0000054 | ribosomal subunit export from nucleus | 1/1235 | 13/10880 | 0.791380750007082 | 0.999997914989212 | 0.999997914989212 | RBM10 | 1 | FALSE | FALSE |
| robust_up | BP | GO:0000097 | sulfur amino acid biosynthetic process | 1/1235 | 13/10880 | 0.791380750007082 | 0.999997914989212 | 0.999997914989212 | MTAP | 1 | FALSE | FALSE |
| robust_up | BP | GO:0000244 | spliceosomal tri-snRNP complex assembly | 1/1235 | 13/10880 | 0.791380750007082 | 0.999997914989212 | 0.999997914989212 | USP4 | 1 | FALSE | FALSE |
| robust_up | BP | GO:0000394 | RNA splicing, via endonucleolytic cleavage and ligation | 1/1235 | 13/10880 | 0.791380750007082 | 0.999997914989212 | 0.999997914989212 | TSEN15 | 1 | FALSE | FALSE |
| robust_up | BP | GO:0001767 | establishment of lymphocyte polarity | 1/1235 | 13/10880 | 0.791380750007082 | 0.999997914989212 | 0.999997914989212 | CYP26B1 | 1 | FALSE | FALSE |
| robust_up | BP | GO:0002755 | MyD88-dependent toll-like receptor signaling pathway | 1/1235 | 13/10880 | 0.791380750007082 | 0.999997914989212 | 0.999997914989212 | IRF7 | 1 | FALSE | FALSE |
| robust_up | BP | GO:0006027 | glycosaminoglycan catabolic process | 1/1235 | 13/10880 | 0.791380750007082 | 0.999997914989212 | 0.999997914989212 | SGSH | 1 | FALSE | FALSE |
| robust_up | BP | GO:0006047 | UDP-N-acetylglucosamine metabolic process | 1/1235 | 13/10880 | 0.791380750007082 | 0.999997914989212 | 0.999997914989212 | GNPDA1 | 1 | FALSE | FALSE |
| robust_up | BP | GO:0006054 | N-acetylneuraminate metabolic process | 1/1235 | 13/10880 | 0.791380750007082 | 0.999997914989212 | 0.999997914989212 | GNPDA1 | 1 | FALSE | FALSE |
| robust_up | BP | GO:0006122 | mitochondrial electron transport, ubiquinol to cytochro | 1/1235 | 13/10880 | 0.791380750007082 | 0.999997914989212 | 0.999997914989212 | UQCRQ | 1 | FALSE | FALSE |
| robust_up | BP | GO:0006177 | GMP biosynthetic process | 1/1235 | 13/10880 | 0.791380750007082 | 0.999997914989212 | 0.999997914989212 | HPRT1 | 1 | FALSE | FALSE |
| robust_up | BP | GO:0006287 | base-excision repair, gap-filling | 1/1235 | 13/10880 | 0.791380750007082 | 0.999997914989212 | 0.999997914989212 | PNKP | 1 | FALSE | FALSE |
| robust_up | BP | GO:0006450 | regulation of translational fidelity | 1/1235 | 13/10880 | 0.791380750007082 | 0.999997914989212 | 0.999997914989212 | TARS2 | 1 | FALSE | FALSE |
| robust_up | BP | GO:0006541 | glutamine metabolic process | 1/1235 | 13/10880 | 0.791380750007082 | 0.999997914989212 | 0.999997914989212 | SIRT4 | 1 | FALSE | FALSE |
| robust_up | BP | GO:0007379 | segment specification | 1/1235 | 13/10880 | 0.791380750007082 | 0.999997914989212 | 0.999997914989212 | IRX3 | 1 | FALSE | FALSE |
| robust_up | BP | GO:0009312 | oligosaccharide biosynthetic process | 1/1235 | 13/10880 | 0.791380750007082 | 0.999997914989212 | 0.999997914989212 | B3GALNT1 | 1 | FALSE | FALSE |
| robust_up | BP | GO:0009651 | response to salt stress | 1/1235 | 13/10880 | 0.791380750007082 | 0.999997914989212 | 0.999997914989212 | BAX | 1 | FALSE | FALSE |
| robust_up | BP | GO:0010984 | regulation of lipoprotein particle clearance | 1/1235 | 13/10880 | 0.791380750007082 | 0.999997914989212 | 0.999997914989212 | CNPY2 | 1 | FALSE | FALSE |
| robust_up | BP | GO:0014046 | dopamine secretion | 1/1235 | 13/10880 | 0.791380750007082 | 0.999997914989212 | 0.999997914989212 | SNCA | 1 | FALSE | FALSE |
| robust_up | BP | GO:0016137 | glycoside metabolic process | 1/1235 | 13/10880 | 0.791380750007082 | 0.999997914989212 | 0.999997914989212 | CBR4 | 1 | FALSE | FALSE |
| robust_up | BP | GO:0021895 | cerebral cortex neuron differentiation | 1/1235 | 13/10880 | 0.791380750007082 | 0.999997914989212 | 0.999997914989212 | HPRT1 | 1 | FALSE | FALSE |
| robust_up | BP | GO:0021983 | pituitary gland development | 1/1235 | 13/10880 | 0.791380750007082 | 0.999997914989212 | 0.999997914989212 | SRD5A1 | 1 | FALSE | FALSE |
| robust_up | BP | GO:0030007 | intracellular potassium ion homeostasis | 1/1235 | 13/10880 | 0.791380750007082 | 0.999997914989212 | 0.999997914989212 | ATP1A3 | 1 | FALSE | FALSE |
| robust_up | BP | GO:0030539 | male genitalia development | 1/1235 | 13/10880 | 0.791380750007082 | 0.999997914989212 | 0.999997914989212 | SRD5A1 | 1 | FALSE | FALSE |

| set | ONTOLOGY | ID | Description | GeneRatio | BgRatio | pvalue | p.adjust | qvalue | geneID | Count | contains_NPPA | contains_NPPB |
|---|---|---|---|---|---|---|---|---|---|---|---|---|
| robust_up | BP | GO:0030852 | regulation of granulocyte differentiation | 1/1235 | 13/10880 | 0.791380750007082 | 0.999997914989212 | 0.999997914989212 | INPP5D | 1 | FALSE | FALSE |
| robust_up | BP | GO:0031268 | pseudopodium organization | 1/1235 | 13/10880 | 0.791380750007082 | 0.999997914989212 | 0.999997914989212 | KIT | 1 | FALSE | FALSE |
| robust_up | BP | GO:0031269 | pseudopodium assembly | 1/1235 | 13/10880 | 0.791380750007082 | 0.999997914989212 | 0.999997914989212 | KIT | 1 | FALSE | FALSE |
| robust_up | BP | GO:0031340 | positive regulation of vesicle fusion | 1/1235 | 13/10880 | 0.791380750007082 | 0.999997914989212 | 0.999997914989212 | SNCA | 1 | FALSE | FALSE |
| robust_up | BP | GO:0032688 | negative regulation of interferon-beta production | 1/1235 | 13/10880 | 0.791380750007082 | 0.999997914989212 | 0.999997914989212 | NLRX1 | 1 | FALSE | FALSE |
| robust_up | BP | GO:0033033 | negative regulation of myeloid cell apoptotic process | 1/1235 | 13/10880 | 0.791380750007082 | 0.999997914989212 | 0.999997914989212 | IRF7 | 1 | FALSE | FALSE |
| robust_up | BP | GO:0033630 | positive regulation of cell adhesion mediated by integrin | 1/1235 | 13/10880 | 0.791380750007082 | 0.999997914989212 | 0.999997914989212 | CIB1 | 1 | FALSE | FALSE |
| robust_up | BP | GO:0033750 | ribosome localization | 1/1235 | 13/10880 | 0.791380750007082 | 0.999997914989212 | 0.999997914989212 | RBM10 | 1 | FALSE | FALSE |
| robust_up | BP | GO:0034656 | nucleobase-containing small molecule catabolic process | 1/1235 | 13/10880 | 0.791380750007082 | 0.999997914989212 | 0.999997914989212 | ADA2 | 1 | FALSE | FALSE |
| robust_up | BP | GO:0035728 | response to hepatocyte growth factor | 1/1235 | 13/10880 | 0.791380750007082 | 0.999997914989212 | 0.999997914989212 | LGMN | 1 | FALSE | FALSE |
| robust_up | BP | GO:0042438 | melanin biosynthetic process | 1/1235 | 13/10880 | 0.791380750007082 | 0.999997914989212 | 0.999997914989212 | TYRP1 | 1 | FALSE | FALSE |
| robust_up | BP | GO:0043201 | response to L-leucine | 1/1235 | 13/10880 | 0.791380750007082 | 0.999997914989212 | 0.999997914989212 | SESN2 | 1 | FALSE | FALSE |
| robust_up | BP | GO:0045176 | apical protein localization | 1/1235 | 13/10880 | 0.791380750007082 | 0.999997914989212 | 0.999997914989212 | JAM3 | 1 | FALSE | FALSE |
| robust_up | BP | GO:0045346 | regulation of MHC class II biosynthetic process | 1/1235 | 13/10880 | 0.791380750007082 | 0.999997914989212 | 0.999997914989212 | RFX5 | 1 | FALSE | FALSE |
| robust_up | BP | GO:0045475 | locomotor rhythm | 1/1235 | 13/10880 | 0.791380750007082 | 0.999997914989212 | 0.999997914989212 | MTA1 | 1 | FALSE | FALSE |
| robust_up | BP | GO:0045623 | negative regulation of T-helper cell differentiation | 1/1235 | 13/10880 | 0.791380750007082 | 0.999997914989212 | 0.999997914989212 | LGALS1 | 1 | FALSE | FALSE |
| robust_up | BP | GO:0045844 | positive regulation of striated muscle tissue developmen | 1/1235 | 13/10880 | 0.791380750007082 | 0.999997914989212 | 0.999997914989212 | MEF2C | 1 | FALSE | FALSE |
| robust_up | BP | GO:0046049 | UMP metabolic process | 1/1235 | 13/10880 | 0.791380750007082 | 0.999997914989212 | 0.999997914989212 | DHODH | 1 | FALSE | FALSE |
| robust_up | BP | GO:0046184 | aldehyde biosynthetic process | 1/1235 | 13/10880 | 0.791380750007082 | 0.999997914989212 | 0.999997914989212 | CLCN2 | 1 | FALSE | FALSE |
| robust_up | BP | GO:0046349 | amino sugar biosynthetic process | 1/1235 | 13/10880 | 0.791380750007082 | 0.999997914989212 | 0.999997914989212 | GNPDA1 | 1 | FALSE | FALSE |
| robust_up | BP | GO:0048368 | lateral mesoderm development | 1/1235 | 13/10880 | 0.791380750007082 | 0.999997914989212 | 0.999997914989212 | DAND5 | 1 | FALSE | FALSE |
| robust_up | BP | GO:0048636 | positive regulation of muscle organ development | 1/1235 | 13/10880 | 0.791380750007082 | 0.999997914989212 | 0.999997914989212 | MEF2C | 1 | FALSE | FALSE |
| robust_up | BP | GO:0048841 | regulation of axon extension involved in axon guidance | 1/1235 | 13/10880 | 0.791380750007082 | 0.999997914989212 | 0.999997914989212 | SEMA5A | 1 | FALSE | FALSE |
| robust_up | BP | GO:0055089 | fatty acid homeostasis | 1/1235 | 13/10880 | 0.791380750007082 | 0.999997914989212 | 0.999997914989212 | GPAM | 1 | FALSE | FALSE |
| robust_up | BP | GO:0060816 | random inactivation of X chromosome | 1/1235 | 13/10880 | 0.791380750007082 | 0.999997914989212 | 0.999997914989212 | HDAC3 | 1 | FALSE | FALSE |
| robust_up | BP | GO:0070920 | regulation of regulatory ncRNA processing | 1/1235 | 13/10880 | 0.791380750007082 | 0.999997914989212 | 0.999997914989212 | TRUB1 | 1 | FALSE | FALSE |
| robust_up | BP | GO:0071071 | regulation of phospholipid biosynthetic process | 1/1235 | 13/10880 | 0.791380750007082 | 0.999997914989212 | 0.999997914989212 | SCP2 | 1 | FALSE | FALSE |
| robust_up | BP | GO:0071211 | protein targeting to vacuole involved in autophagy | 1/1235 | 13/10880 | 0.791380750007082 | 0.999997914989212 | 0.999997914989212 | CLU | 1 | FALSE | FALSE |
| robust_up | BP | GO:0072520 | seminiferous tubule development | 1/1235 | 13/10880 | 0.791380750007082 | 0.999997914989212 | 0.999997914989212 | WDR48 | 1 | FALSE | FALSE |
| robust_up | BP | GO:0072540 | T-helper 17 cell lineage commitment | 1/1235 | 13/10880 | 0.791380750007082 | 0.999997914989212 | 0.999997914989212 | LGALS1 | 1 | FALSE | FALSE |
| robust_up | BP | GO:0090646 | mitochondrial tRNA processing | 1/1235 | 13/10880 | 0.791380750007082 | 0.999997914989212 | 0.999997914989212 | GTPBP3 | 1 | FALSE | FALSE |
| robust_up | BP | GO:0097396 | response to interleukin-17 | 1/1235 | 13/10880 | 0.791380750007082 | 0.999997914989212 | 0.999997914989212 | TRAF2 | 1 | FALSE | FALSE |
| robust_up | BP | GO:0097398 | cellular response to interleukin-17 | 1/1235 | 13/10880 | 0.791380750007082 | 0.999997914989212 | 0.999997914989212 | TRAF2 | 1 | FALSE | FALSE |
| robust_up | BP | GO:0097699 | vascular endothelial cell response to fluid shear stress | 1/1235 | 13/10880 | 0.791380750007082 | 0.999997914989212 | 0.999997914989212 | PRKACB | 1 | FALSE | FALSE |
| robust_up | BP | GO:0110076 | negative regulation of ferroptosis | 1/1235 | 13/10880 | 0.791380750007082 | 0.999997914989212 | 0.999997914989212 | HDAC3 | 1 | FALSE | FALSE |
| robust_up | BP | GO:0140627 | ubiquitin-dependent protein catabolic process via the C | 1/1235 | 13/10880 | 0.791380750007082 | 0.999997914989212 | 0.999997914989212 | RBX1 | 1 | FALSE | FALSE |
| robust_up | BP | GO:1900025 | negative regulation of substrate adhesion-dependent ce | 1/1235 | 13/10880 | 0.791380750007082 | 0.999997914989212 | 0.999997914989212 | GBP1 | 1 | FALSE | FALSE |
| robust_up | BP | GO:1901163 | regulation of trophoblast cell migration | 1/1235 | 13/10880 | 0.791380750007082 | 0.999997914989212 | 0.999997914989212 | C1QBP | 1 | FALSE | FALSE |
| robust_up | BP | GO:1901863 | positive regulation of muscle tissue development | 1/1235 | 13/10880 | 0.791380750007082 | 0.999997914989212 | 0.999997914989212 | MEF2C | 1 | FALSE | FALSE |
| robust_up | BP | GO:1901978 | positive regulation of cell cycle checkpoint | 1/1235 | 13/10880 | 0.791380750007082 | 0.999997914989212 | 0.999997914989212 | MAD2L1 | 1 | FALSE | FALSE |
| robust_up | BP | GO:1902946 | protein localization to early endosome | 1/1235 | 13/10880 | 0.791380750007082 | 0.999997914989212 | 0.999997914989212 | SORL1 | 1 | FALSE | FALSE |
| robust_up | BP | GO:1903859 | regulation of dendrite extension | 1/1235 | 13/10880 | 0.791380750007082 | 0.999997914989212 | 0.999997914989212 | SLC23A2 | 1 | FALSE | FALSE |
| robust_up | BP | GO:1904353 | regulation of telomere capping | 1/1235 | 13/10880 | 0.791380750007082 | 0.999997914989212 | 0.999997914989212 | HNRNPD | 1 | FALSE | FALSE |
| robust_up | BP | GO:1905668 | positive regulation of protein localization to endosome | 1/1235 | 13/10880 | 0.791380750007082 | 0.999997914989212 | 0.999997914989212 | SORL1 | 1 | FALSE | FALSE |
| robust_up | BP | GO:2001258 | negative regulation of cation channel activity | 1/1235 | 13/10880 | 0.791380750007082 | 0.999997914989212 | 0.999997914989212 | SUMO1 | 1 | FALSE | FALSE |
| robust_up | BP | GO:0000266 | mitochondrial fission | 3/1235 | 36/10880 | 0.792165358557802 | 0.999997914989212 | 0.999997914989212 | GDAP1/STAT2/MIEF2 | 3 | FALSE | FALSE |
| robust_up | BP | GO:0001941 | postsynaptic membrane organization | 3/1235 | 36/10880 | 0.792165358557802 | 0.999997914989212 | 0.999997914989212 | FRRS1L/COLQ/SLC30A1 | 3 | FALSE | FALSE |
| robust_up | BP | GO:0006911 | phagocytosis, engulfment | 3/1235 | 36/10880 | 0.792165358557802 | 0.999997914989212 | 0.999997914989212 | CLCN2/BIN2/ITGA2 | 3 | FALSE | FALSE |
| robust_up | BP | GO:0030866 | cortical actin cytoskeleton organization | 3/1235 | 36/10880 | 0.792165358557802 | 0.999997914989212 | 0.999997914989212 | EPB41/FMNL1/FMNL3 | 3 | FALSE | FALSE |
| robust_up | BP | GO:0032615 | interleukin-12 production | 3/1235 | 36/10880 | 0.792165358557802 | 0.999997914989212 | 0.999997914989212 | C1QBP/MDK/HLA-B | 3 | FALSE | FALSE |
| robust_up | BP | GO:0032655 | regulation of interleukin-12 production | 3/1235 | 36/10880 | 0.792165358557802 | 0.999997914989212 | 0.999997914989212 | C1QBP/MDK/HLA-B | 3 | FALSE | FALSE |
| robust_up | BP | GO:0032757 | positive regulation of interleukin-8 production | 3/1235 | 36/10880 | 0.792165358557802 | 0.999997914989212 | 0.999997914989212 | F3/NOD1/CD74 | 3 | FALSE | FALSE |
| robust_up | BP | GO:0044331 | cell-cell adhesion mediated by cadherin | 3/1235 | 36/10880 | 0.792165358557802 | 0.999997914989212 | 0.999997914989212 | CDH24/PLEKHA7/PARP12 | 3 | FALSE | FALSE |
| robust_up | BP | GO:0045047 | protein targeting to ER | 3/1235 | 36/10880 | 0.792165358557802 | 0.999997914989212 | 0.999997914989212 | SEC61A2/SPCS1/TRAM1L1 | 3 | FALSE | FALSE |
| robust_up | BP | GO:0051784 | negative regulation of nuclear division | 3/1235 | 36/10880 | 0.792165358557802 | 0.999997914989212 | 0.999997914989212 | TOM1L2/MAD2L1/CCNB1 | 3 | FALSE | FALSE |
| robust_up | BP | GO:0060443 | mammary gland morphogenesis | 3/1235 | 36/10880 | 0.792165358557802 | 0.999997914989212 | 0.999997914989212 | BAX/ESR1/NR3C1 | 3 | FALSE | FALSE |
| robust_up | BP | GO:0071869 | response to catecholamine | 3/1235 | 36/10880 | 0.792165358557802 | 0.999997914989212 | 0.999997914989212 | APLP1/GNA14/RGS4 | 3 | FALSE | FALSE |
| robust_up | BP | GO:0072528 | pyrimidine-containing compound biosynthetic process | 3/1235 | 36/10880 | 0.792165358557802 | 0.999997914989212 | 0.999997914989212 | CMPK2/DHODH/NME5 | 3 | FALSE | FALSE |
| robust_up | BP | GO:0090049 | regulation of cell migration involved in sprouting angiog | 3/1235 | 36/10880 | 0.792165358557802 | 0.999997914989212 | 0.999997914989212 | HDAC9/CIB1/PLK2 | 3 | FALSE | FALSE |
| robust_up | BP | GO:0090224 | regulation of spindle organization | 3/1235 | 36/10880 | 0.792165358557802 | 0.999997914989212 | 0.999997914989212 | PARP3/RAE1/CCSAP | 3 | FALSE | FALSE |
| robust_up | BP | GO:0140894 | endolysosomal toll-like receptor signaling pathway | 3/1235 | 36/10880 | 0.792165358557802 | 0.999997914989212 | 0.999997914989212 | RNF170/OAS1/RSAD2 | 3 | FALSE | FALSE |
| robust_up | BP | GO:0150052 | regulation of postsynapse assembly | 3/1235 | 36/10880 | 0.792165358557802 | 0.999997914989212 | 0.999997914989212 | ARHGAP33/DOCK10/CPEB3 | 3 | FALSE | FALSE |

| set | ONTOLOGY | ID | Description | GeneRatio | BgRatio | pvalue | p.adjust | qvalue | geneID | Count | contains_NPPA | contains_NPPB |
|---|---|---|---|---|---|---|---|---|---|---|---|---|
| robust_up | BP | GO:2000404 | regulation of T cell migration | 3/1235 | 36/10880 | 0.792165358557802 | 0.999997914989212 | 0.999997914989212 | SPN/ADAM8/ITGA4 | 3 | FALSE | FALSE |
| robust_up | BP | GO:0072593 | reactive oxygen species metabolic process | 16/1235 | 166/10880 | 0.792336004649361 | 0.999997914989212 | 0.999997914989212 | PXDNL/IFI6/SOD1/SESN2/GADD45A/IER3/PRDX3/SOD3 | 16 | FALSE | FALSE |
| robust_up | BP | GO:0032200 | telomere organization | 13/1235 | 137/10880 | 0.792873735645171 | 0.999997914989212 | 0.999997914989212 | PARP3/FBXO4/PNKP/RPA1/HMBOX1/HNRNPD/RUVBL1/ | 13 | FALSE | FALSE |
| robust_up | BP | GO:0000096 | sulfur amino acid metabolic process | 2/1235 | 25/10880 | 0.793704609291783 | 0.999997914989212 | 0.999997914989212 | SMS/MTAP | 2 | FALSE | FALSE |
| robust_up | BP | GO:0000963 | mitochondrial RNA processing | 2/1235 | 25/10880 | 0.793704609291783 | 0.999997914989212 | 0.999997914989212 | GTPBP3/ANGEL2 | 2 | FALSE | FALSE |
| robust_up | BP | GO:0002360 | T cell lineage commitment | 2/1235 | 25/10880 | 0.793704609291783 | 0.999997914989212 | 0.999997914989212 | SPN/LGALS1 | 2 | FALSE | FALSE |
| robust_up | BP | GO:0003299 | muscle hypertrophy in response to stress | 2/1235 | 25/10880 | 0.793704609291783 | 0.999997914989212 | 0.999997914989212 | NPPA/APLN | 2 | TRUE | FALSE |
| robust_up | BP | GO:0006376 | mRNA splice site recognition | 2/1235 | 25/10880 | 0.793704609291783 | 0.999997914989212 | 0.999997914989212 | NOL3/SF3A2 | 2 | FALSE | FALSE |
| robust_up | BP | GO:0006884 | cell volume homeostasis | 2/1235 | 25/10880 | 0.793704609291783 | 0.999997914989212 | 0.999997914989212 | ABCB8/SLC12A9 | 2 | FALSE | FALSE |
| robust_up | BP | GO:0010613 | positive regulation of cardiac muscle hypertrophy | 2/1235 | 25/10880 | 0.793704609291783 | 0.999997914989212 | 0.999997914989212 | APLN/HAND2 | 2 | FALSE | FALSE |
| robust_up | BP | GO:0014742 | positive regulation of muscle hypertrophy | 2/1235 | 25/10880 | 0.793704609291783 | 0.999997914989212 | 0.999997914989212 | APLN/HAND2 | 2 | FALSE | FALSE |
| robust_up | BP | GO:0014887 | cardiac muscle adaptation | 2/1235 | 25/10880 | 0.793704609291783 | 0.999997914989212 | 0.999997914989212 | NPPA/APLN | 2 | TRUE | FALSE |
| robust_up | BP | GO:0014898 | cardiac muscle hypertrophy in response to stress | 2/1235 | 25/10880 | 0.793704609291783 | 0.999997914989212 | 0.999997914989212 | NPPA/APLN | 2 | TRUE | FALSE |
| robust_up | BP | GO:0031295 | T cell costimulation | 2/1235 | 25/10880 | 0.793704609291783 | 0.999997914989212 | 0.999997914989212 | SPN/LGALS1 | 2 | FALSE | FALSE |
| robust_up | BP | GO:0034311 | diol metabolic process | 2/1235 | 25/10880 | 0.793704609291783 | 0.999997914989212 | 0.999997914989212 | PCBD2/QDPR | 2 | FALSE | FALSE |
| robust_up | BP | GO:0035094 | response to nicotine | 2/1235 | 25/10880 | 0.793704609291783 | 0.999997914989212 | 0.999997914989212 | B2M/PENK | 2 | FALSE | FALSE |
| robust_up | BP | GO:0044090 | positive regulation of vacuole organization | 2/1235 | 25/10880 | 0.793704609291783 | 0.999997914989212 | 0.999997914989212 | PIP4K2B/MOAP1 | 2 | FALSE | FALSE |
| robust_up | BP | GO:0050798 | activated T cell proliferation | 2/1235 | 25/10880 | 0.793704609291783 | 0.999997914989212 | 0.999997914989212 | BTN3A1/GPAM | 2 | FALSE | FALSE |
| robust_up | BP | GO:0051457 | maintenance of protein location in nucleus | 2/1235 | 25/10880 | 0.793704609291783 | 0.999997914989212 | 0.999997914989212 | HDAC3/CHCHD10 | 2 | FALSE | FALSE |
| robust_up | BP | GO:0060147 | regulation of post-transcriptional gene silencing | 2/1235 | 25/10880 | 0.793704609291783 | 0.999997914989212 | 0.999997914989212 | TRUB1/MAEL | 2 | FALSE | FALSE |
| robust_up | BP | GO:0070570 | regulation of neuron projection regeneration | 2/1235 | 25/10880 | 0.793704609291783 | 0.999997914989212 | 0.999997914989212 | THY1/PTN | 2 | FALSE | FALSE |
| robust_up | BP | GO:0085020 | protein K6-linked ubiquitination | 2/1235 | 25/10880 | 0.793704609291783 | 0.999997914989212 | 0.999997914989212 | SESN2/RNF25 | 2 | FALSE | FALSE |
| robust_up | BP | GO:0086010 | membrane depolarization during action potential | 2/1235 | 25/10880 | 0.793704609291783 | 0.999997914989212 | 0.999997914989212 | SCN2B/CLCN2 | 2 | FALSE | FALSE |
| robust_up | BP | GO:0090205 | positive regulation of cholesterol metabolic process | 2/1235 | 25/10880 | 0.793704609291783 | 0.999997914989212 | 0.999997914989212 | APOA1/FGF1 | 2 | FALSE | FALSE |
| robust_up | BP | GO:1902042 | negative regulation of extrinsic apoptotic signaling pat | 2/1235 | 25/10880 | 0.793704609291783 | 0.999997914989212 | 0.999997914989212 | ARHGEF2/HMGB2 | 2 | FALSE | FALSE |
| robust_up | BP | GO:1902230 | negative regulation of intrinsic apoptotic signaling pa | 2/1235 | 25/10880 | 0.793704609291783 | 0.999997914989212 | 0.999997914989212 | CLU/CD74 | 2 | FALSE | FALSE |
| robust_up | BP | GO:1902932 | positive regulation of alcohol biosynthetic process | 2/1235 | 25/10880 | 0.793704609291783 | 0.999997914989212 | 0.999997914989212 | FGF1/SNCA | 2 | FALSE | FALSE |
| robust_up | BP | GO:1904358 | positive regulation of telomere maintenance via telomer | 2/1235 | 25/10880 | 0.793704609291783 | 0.999997914989212 | 0.999997914989212 | FBXO4/HNRNPD | 2 | FALSE | FALSE |
| robust_up | BP | GO:0007605 | sensory perception of sound | 8/1235 | 88/10880 | 0.79605107987543 | 0.999997914989212 | 0.999997914989212 | HPN/HOMER2/SOD1/EML2/SRRM4/SLITRK6/ELMOD3/K | 8 | FALSE | FALSE |
| robust_up | BP | GO:0034219 | carbohydrate transmembrane transport | 8/1235 | 88/10880 | 0.79605107987543 | 0.999997914989212 | 0.999997914989212 | CLTCL1/SLC25A27/TMEM144/SLC2A11/SESN2/SLC50A1/ | 8 | FALSE | FALSE |
| robust_up | BP | GO:0034446 | substrate adhesion-dependent cell spreading | 8/1235 | 88/10880 | 0.79605107987543 | 0.999997914989212 | 0.999997914989212 | APOA1/GBP1/ITGA4/C1QBP/MDK/SRCIN1/FZD7/CIB1 | 8 | FALSE | FALSE |
| robust_up | BP | GO:0050727 | regulation of inflammatory response | 24/1235 | 243/10880 | 0.796077412238497 | 0.999997914989212 | 0.999997914989212 | NLRX1/APOA1/SPN/GBP1/PSMB4/ADAM8/PRMT2/RHBD | 24 | FALSE | FALSE |
| robust_up | BP | GO:0007040 | lysosome organization | 9/1235 | 98/10880 | 0.796115505918745 | 0.999997914989212 | 0.999997914989212 | NAGPA/VIPAS39/TMEM9/ARSG/ZKSCAN3/MFSD8/RBX1/ | 9 | FALSE | FALSE |
| robust_up | BP | GO:0032204 | regulation of telomere maintenance | 9/1235 | 98/10880 | 0.796115505918745 | 0.999997914989212 | 0.999997914989212 | PARP3/FBXO4/PNKP/HNRNPD/RUVBL1/TFPT/INO80C/SL | 9 | FALSE | FALSE |
| robust_up | BP | GO:0080171 | lytic vacuole organization | 9/1235 | 98/10880 | 0.796115505918745 | 0.999997914989212 | 0.999997914989212 | NAGPA/VIPAS39/TMEM9/ARSG/ZKSCAN3/MFSD8/RBX1/ | 9 | FALSE | FALSE |
| robust_up | BP | GO:1903036 | positive regulation of response to wounding | 4/1235 | 47/10880 | 0.796472002218766 | 0.999997914989212 | 0.999997914989212 | SMOC2/MDK/F3/PTN | 4 | FALSE | FALSE |
| robust_up | BP | GO:0050770 | regulation of axonogenesis | 10/1235 | 108/10880 | 0.796810389703139 | 0.999997914989212 | 0.999997914989212 | SEMA5A/THY1/BRSK1/MAP6/PLXNC1/PAK1/EPHA7/ME | 10 | FALSE | FALSE |
| robust_up | BP | GO:0031333 | negative regulation of protein-containing complex asse | 11/1235 | 118/10880 | 0.79796427959275 | 0.999997914989212 | 0.999997914989212 | JAM3/SORL1/CRBN/DACT1/STMN1/CLU/EML2/SSH3/TM | 11 | FALSE | FALSE |
| robust_up | BP | GO:0050905 | neuromuscular process | 11/1235 | 118/10880 | 0.79796427959275 | 0.999997914989212 | 0.999997914989212 | TNNI3/TNNI1/CAMTA1/BORCS7/UCHL1/MFSD8/PENK/B | 11 | FALSE | FALSE |
| robust_up | BP | GO:0035194 | regulatory ncRNA-mediated post-transcriptional gene sil | 6/1235 | 68/10880 | 0.798958884916869 | 0.999997914989212 | 0.999997914989212 | TRUB1/AGO4/MIR34AHG/AGO1/RBX1/MAEL | 6 | FALSE | FALSE |
| robust_up | BP | GO:0043367 | CD4-positive, alpha-beta T cell differentiation | 6/1235 | 68/10880 | 0.798958884916869 | 0.999997914989212 | 0.999997914989212 | SPN/STAT4/SHB/MEN1/RSAD2/LGALS1 | 6 | FALSE | FALSE |
| robust_up | BP | GO:0002757 | immune response-activating signaling pathway | 39/1235 | 385/10880 | 0.801131959928899 | 0.999997914989212 | 0.999997914989212 | NLRX1/BAX/PCBP2/THY1/KLHL6/GBP1/LYPLAL1/INPP5 | 39 | FALSE | FALSE |
| robust_up | BP | GO:0042102 | positive regulation of T cell proliferation | 5/1235 | 58/10880 | 0.80294326951053 | 0.999997914989212 | 0.999997914989212 | SPN/PTPRC/CCDC88B/HLA-DMB/GPAM | 5 | FALSE | FALSE |
| robust_up | BP | GO:0048844 | artery morphogenesis | 5/1235 | 58/10880 | 0.80294326951053 | 0.999997914989212 | 0.999997914989212 | MYOCD/PRDM1/MDK/EFEMP2/HAND2 | 5 | FALSE | FALSE |
| robust_up | BP | GO:0061512 | protein localization to cilium | 5/1235 | 58/10880 | 0.80294326951053 | 0.999997914989212 | 0.999997914989212 | FAM149B1/CCDC40/IFT20/ZNF423/IFT80 | 5 | FALSE | FALSE |
| robust_up | BP | GO:0006913 | nucleocytoplasmic transport | 30/1235 | 301/10880 | 0.803542314939506 | 0.999997914989212 | 0.999997914989212 | MDFIC/ANP32A/NUP43/PABPN1/NUP37/RANBP17/XPO | 30 | FALSE | FALSE |
| robust_up | BP | GO:0051169 | nuclear transport | 30/1235 | 301/10880 | 0.803542314939506 | 0.999997914989212 | 0.999997914989212 | MDFIC/ANP32A/NUP43/PABPN1/NUP37/RANBP17/XPO | 30 | FALSE | FALSE |
| robust_up | BP | GO:0031929 | TOR signaling | 15/1235 | 158/10880 | 0.805212246836721 | 0.999997914989212 | 0.999997914989212 | PRKACB/PPDPF/TIPRL/PDCD6/F3/SESN2/HDAC3/MFSD8 | 15 | FALSE | FALSE |
| robust_up | BP | GO:0043122 | regulation of canonical NF-kappaB signal transduction | 25/1235 | 254/10880 | 0.80543829266274 | 0.999997914989212 | 0.999997914989212 | NLRX1/HSPB1/TMED4/EDA2R/PRMT2/TRIM22/LURAP1L | 25 | FALSE | FALSE |
| robust_up | BP | GO:0009135 | purine nucleoside diphosphate metabolic process | 9/1235 | 99/10880 | 0.805742533678353 | 0.999997914989212 | 0.999997914989212 | XPO4/PFKL/DLG2/GUK1/GAPDH/UCHL1/IER3/MFSD8/NT | 9 | FALSE | FALSE |
| robust_up | BP | GO:0009179 | purine ribonucleoside diphosphate metabolic process | 9/1235 | 99/10880 | 0.805742533678353 | 0.999997914989212 | 0.999997914989212 | XPO4/PFKL/DLG2/GUK1/GAPDH/UCHL1/IER3/MFSD8/NT | 9 | FALSE | FALSE |
| robust_up | BP | GO:0035150 | regulation of tube size | 9/1235 | 99/10880 | 0.805742533678353 | 0.999997914989212 | 0.999997914989212 | EXT1/RGS2/NPPA/BBS2/ITGA4/NOS1/APLN/S100A1/SO | 9 | TRUE | FALSE |
| robust_up | BP | GO:0035296 | regulation of tube diameter | 9/1235 | 99/10880 | 0.805742533678353 | 0.999997914989212 | 0.999997914989212 | EXT1/RGS2/NPPA/BBS2/ITGA4/NOS1/APLN/S100A1/SO | 9 | TRUE | FALSE |
| robust_up | BP | GO:0097746 | blood vessel diameter maintenance | 9/1235 | 99/10880 | 0.805742533678353 | 0.999997914989212 | 0.999997914989212 | EXT1/RGS2/NPPA/BBS2/ITGA4/NOS1/APLN/S100A1/SO | 9 | TRUE | FALSE |
| robust_up | BP | GO:0009185 | ribonucleoside diphosphate metabolic process | 10/1235 | 109/10880 | 0.805995081894608 | 0.999997914989212 | 0.999997914989212 | XPO4/PFKL/DLG2/GUK1/GAPDH/UCHL1/IER3/DHODH/M | 10 | FALSE | FALSE |
| robust_up | BP | GO:0038202 | TORC1 signaling | 10/1235 | 109/10880 | 0.805995081894608 | 0.999997914989212 | 0.999997914989212 | PRKACB/PPDPF/SESN2/MFSD8/PRMT1/RBX1/USP4/UBE | 10 | FALSE | FALSE |
| robust_up | BP | GO:0048659 | smooth muscle cell proliferation | 10/1235 | 109/10880 | 0.805995081894608 | 0.999997914989212 | 0.999997914989212 | MYOCD/MNAT1/APLN/PAK1/RBM10/EFEMP2/MEF2C/S | 10 | FALSE | FALSE |
| robust_up | BP | GO:0061351 | neural precursor cell proliferation | 10/1235 | 109/10880 | 0.805995081894608 | 0.999997914989212 | 0.999997914989212 | ACSL6/MDK/HDAC3/ORC3/VEGFC/PTN/KDM2B/IFT20/A | 10 | FALSE | FALSE |
| robust_up | BP | GO:0008643 | carbohydrate transport | 8/1235 | 89/10880 | 0.806168736753219 | 0.999997914989212 | 0.999997914989212 | CLTCL1/SLC25A27/TMEM144/SLC2A11/SESN2/SLC50A1/ | 8 | FALSE | FALSE |
| robust_up | BP | GO:0034243 | regulation of transcription elongation by RNA polymeras | 8/1235 | 89/10880 | 0.806168736753219 | 0.999997914989212 | 0.999997914989212 | MED11/RECQL5/INTS3/MED18/MED22/INTS9/MED31/ | 8 | FALSE | FALSE |
| robust_up | BP | GO:0045664 | regulation of neuron differentiation | 11/1235 | 119/10880 | 0.806748077597748 | 0.999997914989212 | 0.999997914989212 | HMG20A/IMPACT/B2M/IRX3/CDK5RAP3/NAP1L2/NREP/ | 11 | FALSE | FALSE |
| robust_up | BP | GO:0050870 | positive regulation of T cell activation | 16/1235 | 168/10880 | 0.807393307563799 | 0.999997914989212 | 0.999997914989212 | THY1/SPN/ADAM8/PTPRC/MDK/B2M/CCDC88B/SHB/HL | 16 | FALSE | FALSE |

| set | ONTOLOGY | ID | Description | GeneRatio | BgRatio | pvalue | p.adjust | qvalue | geneID | Count | contains_NPPA | contains_NPPB |
|---|---|---|---|---|---|---|---|---|---|---|---|---|
| robust_up | BP | GO:0009066 | aspartate family amino acid metabolic process | 3/1235 | 37/10880 | 0.80749799647061 | 0.999997914989212 | 0.999997914989212 | DDO/SMS/MTAP | 3 | FALSE | FALSE |
| robust_up | BP | GO:0010965 | regulation of mitotic sister chromatid separation | 3/1235 | 37/10880 | 0.80749799647061 | 0.999997914989212 | 0.999997914989212 | MAD2L1/CDC23/CCNB1 | 3 | FALSE | FALSE |
| robust_up | BP | GO:0031124 | mRNA 3'-end processing | 3/1235 | 37/10880 | 0.80749799647061 | 0.999997914989212 | 0.999997914989212 | CSTF3/ANGEL2/CCNB1 | 3 | FALSE | FALSE |
| robust_up | BP | GO:0043030 | regulation of macrophage activation | 3/1235 | 37/10880 | 0.80749799647061 | 0.999997914989212 | 0.999997914989212 | PTPRC/SNCA/CD74 | 3 | FALSE | FALSE |
| robust_up | BP | GO:0050856 | regulation of T cell receptor signaling pathway | 3/1235 | 37/10880 | 0.80749799647061 | 0.999997914989212 | 0.999997914989212 | THY1/GBP1/PTPRC | 3 | FALSE | FALSE |
| robust_up | BP | GO:0051099 | positive regulation of binding | 3/1235 | 37/10880 | 0.80749799647061 | 0.999997914989212 | 0.999997914989212 | EDF1/PARP9/STMN1 | 3 | FALSE | FALSE |
| robust_up | BP | GO:0051965 | positive regulation of synapse assembly | 3/1235 | 37/10880 | 0.80749799647061 | 0.999997914989212 | 0.999997914989212 | IL1RAP/SLITRK6/AGRN | 3 | FALSE | FALSE |
| robust_up | BP | GO:0060688 | regulation of morphogenesis of a branching structure | 3/1235 | 37/10880 | 0.80749799647061 | 0.999997914989212 | 0.999997914989212 | MAGED1/ESR1/MDK | 3 | FALSE | FALSE |
| robust_up | BP | GO:2000772 | regulation of cellular senescence | 3/1235 | 37/10880 | 0.80749799647061 | 0.999997914989212 | 0.999997914989212 | B2M/ZKSCAN3/PLK2 | 3 | FALSE | FALSE |
| robust_up | BP | GO:0003300 | cardiac muscle hypertrophy | 7/1235 | 79/10880 | 0.80753411025045 | 0.999997914989212 | 0.999997914989212 | RGS2/NPPA/APLN/RGS4/PAK1/HAND2/COL14A1 | 7 | TRUE | FALSE |
| robust_up | BP | GO:0030099 | myeloid cell differentiation | 33/1235 | 330/10880 | 0.807592848431425 | 0.999997914989212 | 0.999997914989212 | MTURN/IL34/HMGB3/FECH/TMEM14C/ISG15/INPP5D/A | 33 | FALSE | FALSE |
| robust_up | BP | GO:0090087 | regulation of peptide transport | 12/1235 | 129/10880 | 0.807875589832427 | 0.999997914989212 | 0.999997914989212 | VSNL1/DYNLL1/NR0B2/PFKL/APLN/UQCC2/SIRT4/GPR2 | 12 | FALSE | FALSE |
| robust_up | BP | GO:0009150 | purine ribonucleotide metabolic process | 26/1235 | 264/10880 | 0.808437584851391 | 0.999997914989212 | 0.999997914989212 | NPPA/HPRT1/BPNT1/NDUFB8/NDUFV3/NMNAT1/XPO4/ | 26 | TRUE | FALSE |
| robust_up | BP | GO:0007059 | chromosome segregation | 30/1235 | 302/10880 | 0.809122832673728 | 0.999997914989212 | 0.999997914989212 | MZT1/BEX4/SKA2/NUP43/NUP37/PPP2R2A/EML4/MAD | 30 | FALSE | FALSE |
| robust_up | BP | GO:0001947 | heart looping | 4/1235 | 48/10880 | 0.809900123584161 | 0.999997914989212 | 0.999997914989212 | CCDC40/HAND2/MEF2C/NPHP3 | 4 | FALSE | FALSE |
| robust_up | BP | GO:0006687 | glycosphingolipid metabolic process | 4/1235 | 48/10880 | 0.809900123584161 | 0.999997914989212 | 0.999997914989212 | BAX/B4GALNT1/B3GALNT1/KIT | 4 | FALSE | FALSE |
| robust_up | BP | GO:0007566 | embryo implantation | 4/1235 | 48/10880 | 0.809900123584161 | 0.999997914989212 | 0.999997914989212 | IL11RA/C1QBP/SOD1/TRO | 4 | FALSE | FALSE |
| robust_up | BP | GO:0021872 | forebrain generation of neurons | 4/1235 | 48/10880 | 0.809900123584161 | 0.999997914989212 | 0.999997914989212 | HPRT1/B2M/INHBA/UQCRQ | 4 | FALSE | FALSE |
| robust_up | BP | GO:0032637 | interleukin-8 production | 4/1235 | 48/10880 | 0.809900123584161 | 0.999997914989212 | 0.999997914989212 | PTPRC/F3/NOD1/CD74 | 4 | FALSE | FALSE |
| robust_up | BP | GO:0032677 | regulation of interleukin-8 production | 4/1235 | 48/10880 | 0.809900123584161 | 0.999997914989212 | 0.999997914989212 | PTPRC/F3/NOD1/CD74 | 4 | FALSE | FALSE |
| robust_up | BP | GO:0046637 | regulation of alpha-beta T cell differentiation | 4/1235 | 48/10880 | 0.809900123584161 | 0.999997914989212 | 0.999997914989212 | PRDM1/SHB/NKAP/LGALS1 | 4 | FALSE | FALSE |
| robust_up | BP | GO:0055008 | cardiac muscle tissue morphogenesis | 4/1235 | 48/10880 | 0.809900123584161 | 0.999997914989212 | 0.999997914989212 | MYL2/TNNI3/TNNI1/PTCD2 | 4 | FALSE | FALSE |
| robust_up | BP | GO:0032436 | positive regulation of proteasomal ubiquitin-dependent | 6/1235 | 69/10880 | 0.810233906899989 | 0.999997914989212 | 0.999997914989212 | SUMO1/RCHY1/CLU/PSMD10/RBX1/DNAJB2 | 6 | FALSE | FALSE |
| robust_up | BP | GO:0070167 | regulation of biomineral tissue development | 6/1235 | 69/10880 | 0.810233906899989 | 0.999997914989212 | 0.999997914989212 | ISG15/ATRAID/ASPN/ACVR2A/PTN/MEF2C | 6 | FALSE | FALSE |
| robust_up | BP | GO:2001242 | regulation of intrinsic apoptotic signaling pathway | 14/1235 | 149/10880 | 0.810912905437603 | 0.999997914989212 | 0.999997914989212 | BAX/HSPB1/ARMC10/FZD1/IVNS1ABP/SOD1/CLU/NOL3 | 14 | FALSE | FALSE |
| robust_up | BP | GO:0002279 | mast cell activation involved in immune response | 2/1235 | 26/10880 | 0.811584699062403 | 0.999997914989212 | 0.999997914989212 | PTGDS/KIT | 2 | FALSE | FALSE |
| robust_up | BP | GO:0002335 | mature B cell differentiation | 2/1235 | 26/10880 | 0.811584699062403 | 0.999997914989212 | 0.999997914989212 | DOCK10/LGALS1 | 2 | FALSE | FALSE |
| robust_up | BP | GO:0002448 | mast cell mediated immunity | 2/1235 | 26/10880 | 0.811584699062403 | 0.999997914989212 | 0.999997914989212 | PTGDS/KIT | 2 | FALSE | FALSE |
| robust_up | BP | GO:0006023 | aminoglycan biosynthetic process | 2/1235 | 26/10880 | 0.811584699062403 | 0.999997914989212 | 0.999997914989212 | EXT1/XYLT2 | 2 | FALSE | FALSE |
| robust_up | BP | GO:0009218 | pyrimidine ribonucleotide metabolic process | 2/1235 | 26/10880 | 0.811584699062403 | 0.999997914989212 | 0.999997914989212 | DHODH/NME5 | 2 | FALSE | FALSE |
| robust_up | BP | GO:0031294 | lymphocyte costimulation | 2/1235 | 26/10880 | 0.811584699062403 | 0.999997914989212 | 0.999997914989212 | SPN/LGALS1 | 2 | FALSE | FALSE |
| robust_up | BP | GO:0032373 | positive regulation of sterol transport | 2/1235 | 26/10880 | 0.811584699062403 | 0.999997914989212 | 0.999997914989212 | APOA1/SCP2 | 2 | FALSE | FALSE |
| robust_up | BP | GO:0032376 | positive regulation of cholesterol transport | 2/1235 | 26/10880 | 0.811584699062403 | 0.999997914989212 | 0.999997914989212 | APOA1/SCP2 | 2 | FALSE | FALSE |
| robust_up | BP | GO:0036314 | response to sterol | 2/1235 | 26/10880 | 0.811584699062403 | 0.999997914989212 | 0.999997914989212 | OSBPL7/INHBA | 2 | FALSE | FALSE |
| robust_up | BP | GO:0042417 | dopamine metabolic process | 2/1235 | 26/10880 | 0.811584699062403 | 0.999997914989212 | 0.999997914989212 | HPRT1/SNCA | 2 | FALSE | FALSE |
| robust_up | BP | GO:0050654 | chondroitin sulfate proteoglycan metabolic process | 2/1235 | 26/10880 | 0.811584699062403 | 0.999997914989212 | 0.999997914989212 | EXT1/XYLT2 | 2 | FALSE | FALSE |
| robust_up | BP | GO:0050858 | negative regulation of antigen receptor-mediated signal | 2/1235 | 26/10880 | 0.811584699062403 | 0.999997914989212 | 0.999997914989212 | THY1/GBP1 | 2 | FALSE | FALSE |
| robust_up | BP | GO:0060603 | mammary gland duct morphogenesis | 2/1235 | 26/10880 | 0.811584699062403 | 0.999997914989212 | 0.999997914989212 | ESR1/NR3C1 | 2 | FALSE | FALSE |
| robust_up | BP | GO:0060966 | regulation of gene silencing by regulatory ncRNA | 2/1235 | 26/10880 | 0.811584699062403 | 0.999997914989212 | 0.999997914989212 | TRUB1/MAEL | 2 | FALSE | FALSE |
| robust_up | BP | GO:0070229 | negative regulation of lymphocyte apoptotic process | 2/1235 | 26/10880 | 0.811584699062403 | 0.999997914989212 | 0.999997914989212 | GPAM/CD74 | 2 | FALSE | FALSE |
| robust_up | BP | GO:0071312 | cellular response to alkaloid | 2/1235 | 26/10880 | 0.811584699062403 | 0.999997914989212 | 0.999997914989212 | RECQL5/CASP6 | 2 | FALSE | FALSE |
| robust_up | BP | GO:0090075 | relaxation of muscle | 2/1235 | 26/10880 | 0.811584699062403 | 0.999997914989212 | 0.999997914989212 | RGS2/SOD1 | 2 | FALSE | FALSE |
| robust_up | BP | GO:0090279 | regulation of calcium ion import | 2/1235 | 26/10880 | 0.811584699062403 | 0.999997914989212 | 0.999997914989212 | TRPV3/SLC30A1 | 2 | FALSE | FALSE |
| robust_up | BP | GO:1900746 | regulation of vascular endothelial growth factor signali | 2/1235 | 26/10880 | 0.811584699062403 | 0.999997914989212 | 0.999997914989212 | SMOC2/TSPAN32 | 2 | FALSE | FALSE |
| robust_up | BP | GO:1903055 | positive regulation of extracellular matrix organization | 2/1235 | 26/10880 | 0.811584699062403 | 0.999997914989212 | 0.999997914989212 | EFEMP2/FSCN1 | 2 | FALSE | FALSE |
| robust_up | BP | GO:1990573 | potassium ion import across plasma membrane | 2/1235 | 26/10880 | 0.811584699062403 | 0.999997914989212 | 0.999997914989212 | KCNJ3/ATP1A3 | 2 | FALSE | FALSE |
| robust_up | BP | GO:0060491 | regulation of cell projection assembly | 15/1235 | 159/10880 | 0.812704287602388 | 0.999997914989212 | 0.999997914989212 | LIMK2/RAPGEF6/DYNC2LI1/EVL/KIF24/KCTD17/ODF2L/ | 15 | FALSE | FALSE |
| robust_up | BP | GO:0009617 | response to bacterium | 38/1235 | 378/10880 | 0.812892292455624 | 0.999997914989212 | 0.999997914989212 | GSDMB/SPN/PABPN1/CXCL9/KLHL6/CMPK2/GBP1/ISG15 | 38 | FALSE | FALSE |
| robust_up | BP | GO:2001233 | regulation of apoptotic signaling pathway | 30/1235 | 303/10880 | 0.814592914751016 | 0.999997914989212 | 0.999997914989212 | BAX/HSPB1/MAGED1/CRADD/UNC5B/PTPRC/GHITM/AR | 30 | FALSE | FALSE |
| robust_up | BP | GO:0030509 | BMP signaling pathway | 10/1235 | 110/10880 | 0.814867796415928 | 0.999997914989212 | 0.999997914989212 | SORL1/EXT1/SFRP4/FZD1/ACVR2A/HTRA1/DAND5/PRM | 10 | FALSE | FALSE |
| robust_up | BP | GO:0042273 | ribosomal large subunit biogenesis | 5/1235 | 59/10880 | 0.814897946958852 | 0.999997914989212 | 0.999997914989212 | NLE1/SURF6/MRM2/RPL35A/NSA2 | 5 | FALSE | FALSE |
| robust_up | BP | GO:0061951 | establishment of protein localization to plasma membra | 5/1235 | 59/10880 | 0.814897946958852 | 0.999997914989212 | 0.999997914989212 | KIF13A/SORL1/BBS2/LYPLAL1/GGA3 | 5 | FALSE | FALSE |
| robust_up | BP | GO:1901880 | negative regulation of protein depolymerization | 5/1235 | 59/10880 | 0.814897946958852 | 0.999997914989212 | 0.999997914989212 | MID1/CIB1/ARHGEF2/BBOF1/SPECC1L | 5 | FALSE | FALSE |
| robust_up | BP | GO:0000290 | deadenylation-dependent decapping of nuclear-transcr | 1/1235 | 14/10880 | 0.815089664495096 | 0.999997914989212 | 0.999997914989212 | DCP2 | 1 | FALSE | FALSE |
| robust_up | BP | GO:0006026 | aminoglycan catabolic process | 1/1235 | 14/10880 | 0.815089664495096 | 0.999997914989212 | 0.999997914989212 | SGSH | 1 | FALSE | FALSE |
| robust_up | BP | GO:0006271 | DNA strand elongation involved in DNA replication | 1/1235 | 14/10880 | 0.815089664495096 | 0.999997914989212 | 0.999997914989212 | RFC4 | 1 | FALSE | FALSE |
| robust_up | BP | GO:0006582 | melanin metabolic process | 1/1235 | 14/10880 | 0.815089664495096 | 0.999997914989212 | 0.999997914989212 | TYRP1 | 1 | FALSE | FALSE |
| robust_up | BP | GO:0006620 | post-translational protein targeting to endoplasmic re | 1/1235 | 14/10880 | 0.815089664495096 | 0.999997914989212 | 0.999997914989212 | SEC61A2 | 1 | FALSE | FALSE |
| robust_up | BP | GO:0007187 | G protein-coupled receptor signaling pathway, coupled t | 1/1235 | 14/10880 | 0.815089664495096 | 0.999997914989212 | 0.999997914989212 | CHRM2 | 1 | FALSE | FALSE |
| robust_up | BP | GO:0009068 | aspartate family amino acid catabolic process | 1/1235 | 14/10880 | 0.815089664495096 | 0.999997914989212 | 0.999997914989212 | DDO | 1 | FALSE | FALSE |
| robust_up | BP | GO:0009110 | vitamin biosynthetic process | 1/1235 | 14/10880 | 0.815089664495096 | 0.999997914989212 | 0.999997914989212 | CYP2R1 | 1 | FALSE | FALSE |
| robust_up | BP | GO:0009130 | pyrimidine nucleoside monophosphate biosynthetic pro | 1/1235 | 14/10880 | 0.815089664495096 | 0.999997914989212 | 0.999997914989212 | DHODH | 1 | FALSE | FALSE |

| set | ONTOLOGY | ID | Description | GeneRatio | BgRatio | pvalue | p.adjust | qvalue | geneID | Count | contains_NPPA | contains_NPPB |
|---|---|---|---|---|---|---|---|---|---|---|---|---|
| robust_up | BP | GO:0009173 | pyrimidine ribonucleoside monophosphate metabolic pr | 1/1235 | 14/10880 | 0.815089664495096 | 0.999997914989212 | 0.999997914989212 | DHODH | 1 | FALSE | FALSE |
| robust_up | BP | GO:0009208 | pyrimidine ribonucleoside triphosphate metabolic proce | 1/1235 | 14/10880 | 0.815089664495096 | 0.999997914989212 | 0.999997914989212 | NME5 | 1 | FALSE | FALSE |
| robust_up | BP | GO:0010635 | regulation of mitochondrial fusion | 1/1235 | 14/10880 | 0.815089664495096 | 0.999997914989212 | 0.999997914989212 | OMA1 | 1 | FALSE | FALSE |
| robust_up | BP | GO:0016024 | CDP-diacylglycerol biosynthetic process | 1/1235 | 14/10880 | 0.815089664495096 | 0.999997914989212 | 0.999997914989212 | GPAM | 1 | FALSE | FALSE |
| robust_up | BP | GO:0018394 | peptidyl-lysine acetylation | 1/1235 | 14/10880 | 0.815089664495096 | 0.999997914989212 | 0.999997914989212 | ATAT1 | 1 | FALSE | FALSE |
| robust_up | BP | GO:0021846 | cell proliferation in forebrain | 1/1235 | 14/10880 | 0.815089664495096 | 0.999997914989212 | 0.999997914989212 | DOCK7 | 1 | FALSE | FALSE |
| robust_up | BP | GO:0030167 | proteoglycan catabolic process | 1/1235 | 14/10880 | 0.815089664495096 | 0.999997914989212 | 0.999997914989212 | SGSH | 1 | FALSE | FALSE |
| robust_up | BP | GO:0031998 | regulation of fatty acid beta-oxidation | 1/1235 | 14/10880 | 0.815089664495096 | 0.999997914989212 | 0.999997914989212 | TYSND1 | 1 | FALSE | FALSE |
| robust_up | BP | GO:0034333 | adherens junction assembly | 1/1235 | 14/10880 | 0.815089664495096 | 0.999997914989212 | 0.999997914989212 | JAM3 | 1 | FALSE | FALSE |
| robust_up | BP | GO:0035115 | embryonic forelimb morphogenesis | 1/1235 | 14/10880 | 0.815089664495096 | 0.999997914989212 | 0.999997914989212 | TBX5 | 1 | FALSE | FALSE |
| robust_up | BP | GO:0035116 | embryonic hindlimb morphogenesis | 1/1235 | 14/10880 | 0.815089664495096 | 0.999997914989212 | 0.999997914989212 | AFF3 | 1 | FALSE | FALSE |
| robust_up | BP | GO:0035672 | oligopeptide transmembrane transport | 1/1235 | 14/10880 | 0.815089664495096 | 0.999997914989212 | 0.999997914989212 | SLC26A6 | 1 | FALSE | FALSE |
| robust_up | BP | GO:0042745 | circadian sleep/wake cycle | 1/1235 | 14/10880 | 0.815089664495096 | 0.999997914989212 | 0.999997914989212 | PTGDS | 1 | FALSE | FALSE |
| robust_up | BP | GO:0042795 | snRNA transcription by RNA polymerase II | 1/1235 | 14/10880 | 0.815089664495096 | 0.999997914989212 | 0.999997914989212 | SNAPC3 | 1 | FALSE | FALSE |
| robust_up | BP | GO:0043388 | positive regulation of DNA binding | 1/1235 | 14/10880 | 0.815089664495096 | 0.999997914989212 | 0.999997914989212 | EDF1 | 1 | FALSE | FALSE |
| robust_up | BP | GO:0043517 | positive regulation of DNA damage response, signal tran | 1/1235 | 14/10880 | 0.815089664495096 | 0.999997914989212 | 0.999997914989212 | ZNHIT1 | 1 | FALSE | FALSE |
| robust_up | BP | GO:0044550 | secondary metabolite biosynthetic process | 1/1235 | 14/10880 | 0.815089664495096 | 0.999997914989212 | 0.999997914989212 | TYRP1 | 1 | FALSE | FALSE |
| robust_up | BP | GO:0045342 | MHC class II biosynthetic process | 1/1235 | 14/10880 | 0.815089664495096 | 0.999997914989212 | 0.999997914989212 | RFX5 | 1 | FALSE | FALSE |
| robust_up | BP | GO:0045624 | positive regulation of T-helper cell differentiation | 1/1235 | 14/10880 | 0.815089664495096 | 0.999997914989212 | 0.999997914989212 | SHB | 1 | FALSE | FALSE |
| robust_up | BP | GO:0046040 | IMP metabolic process | 1/1235 | 14/10880 | 0.815089664495096 | 0.999997914989212 | 0.999997914989212 | HPRT1 | 1 | FALSE | FALSE |
| robust_up | BP | GO:0048308 | organelle inheritance | 1/1235 | 14/10880 | 0.815089664495096 | 0.999997914989212 | 0.999997914989212 | VRK1 | 1 | FALSE | FALSE |
| robust_up | BP | GO:0048313 | Golgi inheritance | 1/1235 | 14/10880 | 0.815089664495096 | 0.999997914989212 | 0.999997914989212 | VRK1 | 1 | FALSE | FALSE |
| robust_up | BP | GO:0048385 | regulation of retinoic acid receptor signaling pathway | 1/1235 | 14/10880 | 0.815089664495096 | 0.999997914989212 | 0.999997914989212 | CYP26B1 | 1 | FALSE | FALSE |
| robust_up | BP | GO:0048641 | regulation of skeletal muscle tissue development | 1/1235 | 14/10880 | 0.815089664495096 | 0.999997914989212 | 0.999997914989212 | MEF2C | 1 | FALSE | FALSE |
| robust_up | BP | GO:0051383 | kinetochore organization | 1/1235 | 14/10880 | 0.815089664495096 | 0.999997914989212 | 0.999997914989212 | POGZ | 1 | FALSE | FALSE |
| robust_up | BP | GO:0060143 | positive regulation of syncytium formation by plasma m | 1/1235 | 14/10880 | 0.815089664495096 | 0.999997914989212 | 0.999997914989212 | CXCL9 | 1 | FALSE | FALSE |
| robust_up | BP | GO:0060413 | atrial septum morphogenesis | 1/1235 | 14/10880 | 0.815089664495096 | 0.999997914989212 | 0.999997914989212 | TBX5 | 1 | FALSE | FALSE |
| robust_up | BP | GO:0061668 | mitochondrial ribosome assembly | 1/1235 | 14/10880 | 0.815089664495096 | 0.999997914989212 | 0.999997914989212 | MRM2 | 1 | FALSE | FALSE |
| robust_up | BP | GO:0061734 | type 2 mitophagy | 1/1235 | 14/10880 | 0.815089664495096 | 0.999997914989212 | 0.999997914989212 | TOMM7 | 1 | FALSE | FALSE |
| robust_up | BP | GO:0062149 | detection of stimulus involved in sensory perception of | 1/1235 | 14/10880 | 0.815089664495096 | 0.999997914989212 | 0.999997914989212 | ITGA2 | 1 | FALSE | FALSE |
| robust_up | BP | GO:0071280 | cellular response to copper ion | 1/1235 | 14/10880 | 0.815089664495096 | 0.999997914989212 | 0.999997914989212 | SNCA | 1 | FALSE | FALSE |
| robust_up | BP | GO:0090158 | endoplasmic reticulum membrane organization | 1/1235 | 14/10880 | 0.815089664495096 | 0.999997914989212 | 0.999997914989212 | BNIP1 | 1 | FALSE | FALSE |
| robust_up | BP | GO:0090280 | positive regulation of calcium ion import | 1/1235 | 14/10880 | 0.815089664495096 | 0.999997914989212 | 0.999997914989212 | TRPV3 | 1 | FALSE | FALSE |
| robust_up | BP | GO:0098693 | regulation of synaptic vesicle cycle | 1/1235 | 14/10880 | 0.815089664495096 | 0.999997914989212 | 0.999997914989212 | BSN | 1 | FALSE | FALSE |
| robust_up | BP | GO:0099116 | tRNA 5'-end processing | 1/1235 | 14/10880 | 0.815089664495096 | 0.999997914989212 | 0.999997914989212 | POP5 | 1 | FALSE | FALSE |
| robust_up | BP | GO:0099150 | regulation of postsynaptic specialization assembly | 1/1235 | 14/10880 | 0.815089664495096 | 0.999997914989212 | 0.999997914989212 | IL1RAP | 1 | FALSE | FALSE |
| robust_up | BP | GO:0099638 | endosome to plasma membrane protein transport | 1/1235 | 14/10880 | 0.815089664495096 | 0.999997914989212 | 0.999997914989212 | SORL1 | 1 | FALSE | FALSE |
| robust_up | BP | GO:0140588 | chromatin looping | 1/1235 | 14/10880 | 0.815089664495096 | 0.999997914989212 | 0.999997914989212 | PCBP2 | 1 | FALSE | FALSE |
| robust_up | BP | GO:0170043 | non-proteinogenic amino acid biosynthetic process | 1/1235 | 14/10880 | 0.815089664495096 | 0.999997914989212 | 0.999997914989212 | ALDH18A1 | 1 | FALSE | FALSE |
| robust_up | BP | GO:1900006 | positive regulation of dendrite development | 1/1235 | 14/10880 | 0.815089664495096 | 0.999997914989212 | 0.999997914989212 | PTN | 1 | FALSE | FALSE |
| robust_up | BP | GO:1901658 | glycosyl compound catabolic process | 1/1235 | 14/10880 | 0.815089664495096 | 0.999997914989212 | 0.999997914989212 | ADA2 | 1 | FALSE | FALSE |
| robust_up | BP | GO:1901881 | positive regulation of protein depolymerization | 1/1235 | 14/10880 | 0.815089664495096 | 0.999997914989212 | 0.999997914989212 | SEMA5A | 1 | FALSE | FALSE |
| robust_up | BP | GO:1902165 | regulation of intrinsic apoptotic signaling pathway in | 1/1235 | 14/10880 | 0.815089664495096 | 0.999997914989212 | 0.999997914989212 | CD74 | 1 | FALSE | FALSE |
| robust_up | BP | GO:1903523 | negative regulation of blood circulation | 1/1235 | 14/10880 | 0.815089664495096 | 0.999997914989212 | 0.999997914989212 | BIN1 | 1 | FALSE | FALSE |
| robust_up | BP | GO:1904862 | inhibitory synapse assembly | 1/1235 | 14/10880 | 0.815089664495096 | 0.999997914989212 | 0.999997914989212 | GABRE | 1 | FALSE | FALSE |
| robust_up | BP | GO:1904889 | regulation of excitatory synapse assembly | 1/1235 | 14/10880 | 0.815089664495096 | 0.999997914989212 | 0.999997914989212 | IL1RAP | 1 | FALSE | FALSE |
| robust_up | BP | GO:1905666 | regulation of protein localization to endosome | 1/1235 | 14/10880 | 0.815089664495096 | 0.999997914989212 | 0.999997914989212 | SORL1 | 1 | FALSE | FALSE |
| robust_up | BP | GO:1990403 | embryonic brain development | 1/1235 | 14/10880 | 0.815089664495096 | 0.999997914989212 | 0.999997914989212 | MKS1 | 1 | FALSE | FALSE |
| robust_up | BP | GO:2000671 | regulation of motor neuron apoptotic process | 1/1235 | 14/10880 | 0.815089664495096 | 0.999997914989212 | 0.999997914989212 | BAX | 1 | FALSE | FALSE |
| robust_up | BP | GO:2000767 | positive regulation of cytoplasmic translation | 1/1235 | 14/10880 | 0.815089664495096 | 0.999997914989212 | 0.999997914989212 | HNRNPD | 1 | FALSE | FALSE |
| robust_up | BP | GO:0048469 | cell maturation | 11/1235 | 120/10880 | 0.815246962636455 | 0.999997914989212 | 0.999997914989212 | IRX5/DLD/RAB24/SHB/TMEM79/SRRM4/SLC26A6/FLVC | 11 | FALSE | FALSE |
| robust_up | BP | GO:0090101 | negative regulation of transmembrane receptor protein | 11/1235 | 120/10880 | 0.815246962636455 | 0.999997914989212 | 0.999997914989212 | SORL1/PMEPA1/FZD1/RASL11B/ASPN/HTRA1/DAND5/P | 11 | FALSE | FALSE |
| robust_up | BP | GO:0120034 | positive regulation of plasma membrane bounded cell p[illegible] | 8/1235 | 90/10880 | 0.815901451079008 | 0.999997914989212 | 0.999997914989212 | RAPGEF6/KCTD17/WRAP73/FSCN1/IFT20/AGRN/KIT/PP | 8 | FALSE | FALSE |
| robust_up | BP | GO:0002062 | chondrocyte differentiation | 7/1235 | 80/10880 | 0.817762872007343 | 0.999997914989212 | 0.999997914989212 | EXT1/MDK/TGFBI/FGFR3/MEF2C/IFT80/COL27A1 | 7 | FALSE | FALSE |
| robust_up | BP | GO:0030512 | negative regulation of transforming growth factor beta | 7/1235 | 80/10880 | 0.817762872007343 | 0.999997914989212 | 0.999997914989212 | PMEPA1/RASL11B/ASPN/HTRA1/DAND5/PIN1/INTS9 | 7 | FALSE | FALSE |
| robust_up | BP | GO:0097190 | apoptotic signaling pathway | 49/1235 | 482/10880 | 0.818538903568234 | 0.999997914989212 | 0.999997914989212 | BAX/HSPB1/SPN/EDA2R/MAGED1/RPS27L/CRADD/UNC[illegible] | 49 | FALSE | FALSE |
| robust_up | BP | GO:0007088 | regulation of mitotic nuclear division | 6/1235 | 70/10880 | 0.821007902980826 | 0.999997914989212 | 0.999997914989212 | TOM1L2/MAD2L1/CCDC8/CDC23/PIN1/CCNB1 | 6 | FALSE | FALSE |
| robust_up | BP | GO:0060021 | roof of mouth development | 6/1235 | 70/10880 | 0.821007902980826 | 0.999997914989212 | 0.999997914989212 | SUMO1/FZD1/FZD2/INHBA/HAND2/ITGB6 | 6 | FALSE | FALSE |
| robust_up | BP | GO:0000387 | spliceosomal snRNP assembly | 3/1235 | 38/10880 | 0.821865115139033 | 0.999997914989212 | 0.999997914989212 | LSM4/USP4/SMN1 | 3 | FALSE | FALSE |
| robust_up | BP | GO:0061178 | regulation of insulin secretion involved in cellular respo | 3/1235 | 38/10880 | 0.821865115139033 | 0.999997914989212 | 0.999997914989212 | VSNL1/DYNLL1/GPR27 | 3 | FALSE | FALSE |
| robust_up | BP | GO:0030865 | cortical cytoskeleton organization | 4/1235 | 49/10880 | 0.822595681755422 | 0.999997914989212 | 0.999997914989212 | EPB41/RHOBTB1/FMNL1/FMNL3 | 4 | FALSE | FALSE |
| robust_up | BP | GO:0048278 | vesicle docking | 4/1235 | 49/10880 | 0.822595681755422 | 0.999997914989212 | 0.999997914989212 | SNPH/STX16/SYTL2/PPFIA3 | 4 | FALSE | FALSE |

| set | ONTOLOGY | ID | Description | GeneRatio | BgRatio | pvalue | p.adjust | qvalue | geneID | Count | contains_NPPA | contains_NPPB |
|---|---|---|---|---|---|---|---|---|---|---|---|---|
| robust_up | BP | GO:0060390 | regulation of SMAD protein signal transduction | 4/1235 | 49/10880 | 0.822595681755422 | 0.999997914989212 | 0.999997914989212 | PMEPA1/ACVR2A/INHBA/PIN1 | 4 | FALSE | FALSE |
| robust_up | BP | GO:0086002 | cardiac muscle cell action potential involved in contracti | 4/1235 | 49/10880 | 0.822595681755422 | 0.999997914989212 | 0.999997914989212 | SCN2B/NOS1/KCNJ3/BIN1 | 4 | FALSE | FALSE |
| robust_up | BP | GO:0000377 | RNA splicing, via transesterification reactions with bulg | 27/1235 | 276/10880 | 0.822625739549613 | 0.999997914989212 | 0.999997914989212 | SCAF11/PPIE/SNRPB2/LSM7/SF3B6/PPWD1/DDX39B/P | 27 | FALSE | FALSE |
| robust_up | BP | GO:0000398 | mRNA splicing, via spliceosome | 27/1235 | 276/10880 | 0.822625739549613 | 0.999997914989212 | 0.999997914989212 | SCAF11/PPIE/SNRPB2/LSM7/SF3B6/PPWD1/DDX39B/P | 27 | FALSE | FALSE |
| robust_up | BP | GO:0048285 | organelle fission | 31/1235 | 314/10880 | 0.822712656176995 | 0.999997914989212 | 0.999997914989212 | MZT1/SKA2/TMCC1/TOM1L2/PEX19/EML4/MYBL1/MAD | 31 | FALSE | FALSE |
| robust_up | BP | GO:0008217 | regulation of blood pressure | 11/1235 | 121/10880 | 0.82346379613383 | 0.999997914989212 | 0.999997914989212 | EXT1/NPPA/MME/TNNI3/NOS1/APLN/SOD1/ADH5/IER3 | 11 | TRUE | FALSE |
| robust_up | BP | GO:0002221 | pattern recognition receptor signaling pathway | 23/1235 | 238/10880 | 0.823890325188809 | 0.999997914989212 | 0.999997914989212 | NLRX1/PCBP2/LYPLAL1/ATAT1/RNF170/OAS3/OAS1/DDX | 23 | FALSE | FALSE |
| robust_up | BP | GO:0000422 | autophagy of mitochondrion | 9/1235 | 101/10880 | 0.823966912022198 | 0.999997914989212 | 0.999997914989212 | GABARAPL2/USP30/FUNDC1/CAMKK2/ATG4C/RBX1/O | 9 | FALSE | FALSE |
| robust_up | BP | GO:0042177 | negative regulation of protein catabolic process | 9/1235 | 101/10880 | 0.823966912022198 | 0.999997914989212 | 0.999997914989212 | GABARAPL2/ATRAID/MAD2L1/CDK5RAP3/RBX1/PIN1/M | 9 | FALSE | FALSE |
| robust_up | BP | GO:0050670 | regulation of lymphocyte proliferation | 13/1235 | 141/10880 | 0.824728273307446 | 0.999997914989212 | 0.999997914989212 | TNFRSF4/SPN/INPP5D/PTPRC/TSPAN32/CCDC88B/GNR | 13 | FALSE | FALSE |
| robust_up | BP | GO:0006690 | icosanoid metabolic process | 5/1235 | 60/10880 | 0.826264366417656 | 0.999997914989212 | 0.999997914989212 | MGST3/PTGDS/CASP1/CTHRC1/CD74 | 5 | FALSE | FALSE |
| robust_up | BP | GO:0015807 | L-amino acid transport | 5/1235 | 60/10880 | 0.826264366417656 | 0.999997914989212 | 0.999997914989212 | GRM1/SLC43A2/TTYH2/SERINC5/SLC38A6 | 5 | FALSE | FALSE |
| robust_up | BP | GO:0021766 | hippocampus development | 5/1235 | 60/10880 | 0.826264366417656 | 0.999997914989212 | 0.999997914989212 | BBS2/ATAT1/MDK/UQCRQ/SRD5A1 | 5 | FALSE | FALSE |
| robust_up | BP | GO:0030166 | proteoglycan biosynthetic process | 5/1235 | 60/10880 | 0.826264366417656 | 0.999997914989212 | 0.999997914989212 | EXT1/CHST10/GAL3ST3/EXTL1/XYLT2 | 5 | FALSE | FALSE |
| robust_up | BP | GO:0034198 | cellular response to amino acid starvation | 5/1235 | 60/10880 | 0.826264366417656 | 0.999997914989212 | 0.999997914989212 | IMPACT/SESN2/PRMT1/RBX1/TFEB | 5 | FALSE | FALSE |
| robust_up | BP | GO:0014897 | striated muscle hypertrophy | 7/1235 | 81/10880 | 0.827563643532566 | 0.999997914989212 | 0.999997914989212 | RGS2/NPPA/APLN/RGS4/PAK1/HAND2/COL14A1 | 7 | TRUE | FALSE |
| robust_up | BP | GO:0007249 | canonical NF-kappaB signal transduction | 27/1235 | 277/10880 | 0.828062637299287 | 0.999997914989212 | 0.999997914989212 | NLRX1/HSPB1/TMED4/EDA2R/ADAM8/PRMT2/TRIM22/ | 27 | FALSE | FALSE |
| robust_up | BP | GO:0002431 | Fc receptor mediated stimulatory signaling pathway | 2/1235 | 27/10880 | 0.828067591768361 | 0.999997914989212 | 0.999997914989212 | PTPRC/PAK1 | 2 | FALSE | FALSE |
| robust_up | BP | GO:0003171 | atrioventricular valve development | 2/1235 | 27/10880 | 0.828067591768361 | 0.999997914989212 | 0.999997914989212 | MDM4/TBX5 | 2 | FALSE | FALSE |
| robust_up | BP | GO:0006688 | glycosphingolipid biosynthetic process | 2/1235 | 27/10880 | 0.828067591768361 | 0.999997914989212 | 0.999997914989212 | B4GALNT1/B3GALNT1 | 2 | FALSE | FALSE |
| robust_up | BP | GO:0007094 | mitotic spindle assembly checkpoint signaling | 2/1235 | 27/10880 | 0.828067591768361 | 0.999997914989212 | 0.999997914989212 | MAD2L1/CCNB1 | 2 | FALSE | FALSE |
| robust_up | BP | GO:0009226 | nucleotide-sugar biosynthetic process | 2/1235 | 27/10880 | 0.828067591768361 | 0.999997914989212 | 0.999997914989212 | MPI/GNPDA1 | 2 | FALSE | FALSE |
| robust_up | BP | GO:0042558 | pteridine-containing compound metabolic process | 2/1235 | 27/10880 | 0.828067591768361 | 0.999997914989212 | 0.999997914989212 | PCBD2/QDPR | 2 | FALSE | FALSE |
| robust_up | BP | GO:0045070 | positive regulation of viral genome replication | 2/1235 | 27/10880 | 0.828067591768361 | 0.999997914989212 | 0.999997914989212 | PPIE/IFIT1 | 2 | FALSE | FALSE |
| robust_up | BP | GO:0045124 | regulation of bone resorption | 2/1235 | 27/10880 | 0.828067591768361 | 0.999997914989212 | 0.999997914989212 | ADAM8/INPP5D | 2 | FALSE | FALSE |
| robust_up | BP | GO:0045622 | regulation of T-helper cell differentiation | 2/1235 | 27/10880 | 0.828067591768361 | 0.999997914989212 | 0.999997914989212 | SHB/LGALS1 | 2 | FALSE | FALSE |
| robust_up | BP | GO:0052652 | cyclic purine nucleotide metabolic process | 2/1235 | 27/10880 | 0.828067591768361 | 0.999997914989212 | 0.999997914989212 | NPPA/ADCY7 | 2 | TRUE | FALSE |
| robust_up | BP | GO:0055078 | sodium ion homeostasis | 2/1235 | 27/10880 | 0.828067591768361 | 0.999997914989212 | 0.999997914989212 | EXT1/ATP1A3 | 2 | FALSE | FALSE |
| robust_up | BP | GO:0070498 | interleukin-1-mediated signaling pathway | 2/1235 | 27/10880 | 0.828067591768361 | 0.999997914989212 | 0.999997914989212 | IL1RAP/CASP1 | 2 | FALSE | FALSE |
| robust_up | BP | GO:0071173 | spindle assembly checkpoint signaling | 2/1235 | 27/10880 | 0.828067591768361 | 0.999997914989212 | 0.999997914989212 | MAD2L1/CCNB1 | 2 | FALSE | FALSE |
| robust_up | BP | GO:0071174 | mitotic spindle checkpoint signaling | 2/1235 | 27/10880 | 0.828067591768361 | 0.999997914989212 | 0.999997914989212 | MAD2L1/CCNB1 | 2 | FALSE | FALSE |
| robust_up | BP | GO:0090140 | regulation of mitochondrial fission | 2/1235 | 27/10880 | 0.828067591768361 | 0.999997914989212 | 0.999997914989212 | STAT2/MIEF2 | 2 | FALSE | FALSE |
| robust_up | BP | GO:0097028 | dendritic cell differentiation | 2/1235 | 27/10880 | 0.828067591768361 | 0.999997914989212 | 0.999997914989212 | ITGB6/HLA-B | 2 | FALSE | FALSE |
| robust_up | BP | GO:1903170 | negative regulation of calcium ion transmembrane trans | 2/1235 | 27/10880 | 0.828067591768361 | 0.999997914989212 | 0.999997914989212 | NOS1/BIN1 | 2 | FALSE | FALSE |
| robust_up | BP | GO:2000648 | positive regulation of stem cell proliferation | 2/1235 | 27/10880 | 0.828067591768361 | 0.999997914989212 | 0.999997914989212 | PTPRC/VEGFC | 2 | FALSE | FALSE |
| robust_up | BP | GO:0006417 | regulation of translation | 33/1235 | 334/10880 | 0.828093465776681 | 0.999997914989212 | 0.999997914989212 | HSPB1/RGS2/SEPSECS/IMPACT/APLP1/FBXO4/RPS27L | 33 | FALSE | FALSE |
| robust_up | BP | GO:0051640 | organelle localization | 48/1235 | 475/10880 | 0.828393056369957 | 0.999997914989212 | 0.999997914989212 | TSPAN9/KIF13A/CADPS/SKA2/BRSK1/TRAPPC2/KLHL12 | 48 | FALSE | FALSE |
| robust_up | BP | GO:0051017 | actin filament bundle assembly | 12/1235 | 132/10880 | 0.831568258181236 | 0.999997914989212 | 0.999997914989212 | APOA1/FHOD3/TTC8/EVL/LIMD2/PAK1/STMN1/PHLDB2 | 12 | FALSE | FALSE |
| robust_up | BP | GO:0016125 | sterol metabolic process | 10/1235 | 112/10880 | 0.831691752152671 | 0.999997914989212 | 0.999997914989212 | APOA1/FECH/NR0B2/CYP11A1/FGF1/MSMO1/LMF1/AR[illegible] | 10 | FALSE | FALSE |
| robust_up | BP | GO:1902652 | secondary alcohol metabolic process | 10/1235 | 112/10880 | 0.831691752152671 | 0.999997914989212 | 0.999997914989212 | APOA1/FECH/NR0B2/CYP11A1/FGF1/CYP2R1/MSMO1/L | 10 | FALSE | FALSE |
| robust_up | BP | GO:0044843 | cell cycle G1/S phase transition | 18/1235 | 191/10880 | 0.831695736732147 | 0.999997914989212 | 0.999997914989212 | CCND1/RPS27L/PRMT2/DACT1/CDC25A/MNAT1/ECD/C[illegible] | 18 | FALSE | FALSE |
| robust_up | BP | GO:0090150 | establishment of protein localization to membrane | 22/1235 | 230/10880 | 0.833278548177795 | 0.999997914989212 | 0.999997914989212 | EMC2/KIF13A/BAX/SORL1/COLQ/PEX19/BBS2/WDR83O | 22 | FALSE | FALSE |
| robust_up | BP | GO:0010977 | negative regulation of neuron projection development | 8/1235 | 92/10880 | 0.834235390426877 | 0.999997914989212 | 0.999997914989212 | SEMA5A/THY1/GFAP/B2M/ITM2C/EPHA7/CIB1/SEMA6C | 8 | FALSE | FALSE |
| robust_up | BP | GO:0015718 | monocarboxylic acid transport | 8/1235 | 92/10880 | 0.834235390426877 | 0.999997914989212 | 0.999997914989212 | SLC16A9/SLC6A13/SLC16A14/ABCG2/SLC26A6/SLC16A5 | 8 | FALSE | FALSE |
| robust_up | BP | GO:0044272 | sulfur compound biosynthetic process | 8/1235 | 92/10880 | 0.834235390426877 | 0.999997914989212 | 0.999997914989212 | HSD17B12/PPCS/ACSL6/DLD/SIRT4/MTAP/CBR4/SNCA | 8 | FALSE | FALSE |
| robust_up | BP | GO:0001954 | positive regulation of cell-matrix adhesion | 4/1235 | 50/10880 | 0.834582191017807 | 0.999997914989212 | 0.999997914989212 | THY1/COL16A1/EFEMP2/CIB1 | 4 | FALSE | FALSE |
| robust_up | BP | GO:0034103 | regulation of tissue remodeling | 4/1235 | 50/10880 | 0.834582191017807 | 0.999997914989212 | 0.999997914989212 | ADAM8/INPP5D/MDK/HAND2 | 4 | FALSE | FALSE |
| robust_up | BP | GO:0048255 | mRNA stabilization | 4/1235 | 50/10880 | 0.834582191017807 | 0.999997914989212 | 0.999997914989212 | HNRNPD/RBM10/TRAF2/ANGEL2 | 4 | FALSE | FALSE |
| robust_up | BP | GO:0048814 | regulation of dendrite morphogenesis | 4/1235 | 50/10880 | 0.834582191017807 | 0.999997914989212 | 0.999997914989212 | CAMK2B/MAPRE3/SLC30A1/SARM1 | 4 | FALSE | FALSE |
| robust_up | BP | GO:0032496 | response to lipopolysaccharide | 20/1235 | 211/10880 | 0.835228773013508 | 0.999997914989212 | 0.999997914989212 | PABPN1/CXCL9/CMPK2/DIO2/NOS1/ADH5/B2M/PRDX3/ | 20 | FALSE | FALSE |
| robust_up | BP | GO:0002762 | negative regulation of myeloid leukocyte differentiation | 3/1235 | 39/10880 | 0.835307142018388 | 0.999997914989212 | 0.999997914989212 | INPP5D/LRRC17/INHBA | 3 | FALSE | FALSE |
| robust_up | BP | GO:0002763 | positive regulation of myeloid leukocyte differentiation | 3/1235 | 39/10880 | 0.835307142018388 | 0.999997914989212 | 0.999997914989212 | IL34/CASP8/CD74 | 3 | FALSE | FALSE |
| robust_up | BP | GO:0030203 | glycosaminoglycan metabolic process | 3/1235 | 39/10880 | 0.835307142018388 | 0.999997914989212 | 0.999997914989212 | EXT1/SGSH/XYLT2 | 3 | FALSE | FALSE |
| robust_up | BP | GO:0042551 | neuron maturation | 3/1235 | 39/10880 | 0.835307142018388 | 0.999997914989212 | 0.999997914989212 | IRX5/SRRM4/AGRN | 3 | FALSE | FALSE |
| robust_up | BP | GO:0044546 | NLRP3 inflammasome complex assembly | 3/1235 | 39/10880 | 0.835307142018388 | 0.999997914989212 | 0.999997914989212 | ATAT1/KCNK13/CARD8 | 3 | FALSE | FALSE |
| robust_up | BP | GO:0071025 | RNA surveillance | 3/1235 | 39/10880 | 0.835307142018388 | 0.999997914989212 | 0.999997914989212 | INTS3/RBX1/INTS9 | 3 | FALSE | FALSE |
| robust_up | BP | GO:0085029 | extracellular matrix assembly | 3/1235 | 39/10880 | 0.835307142018388 | 0.999997914989212 | 0.999997914989212 | PXDNL/THSD4/EFEMP2 | 3 | FALSE | FALSE |
| robust_up | BP | GO:0141085 | regulation of inflammasome-mediated signaling pathwa | 3/1235 | 39/10880 | 0.835307142018388 | 0.999997914989212 | 0.999997914989212 | ATAT1/KCNK13/CARD8 | 3 | FALSE | FALSE |
| robust_up | BP | GO:1902930 | regulation of alcohol biosynthetic process | 3/1235 | 39/10880 | 0.835307142018388 | 0.999997914989212 | 0.999997914989212 | CLCN2/FGF1/SNCA | 3 | FALSE | FALSE |
| robust_up | BP | GO:2000107 | negative regulation of leukocyte apoptotic process | 3/1235 | 39/10880 | 0.835307142018388 | 0.999997914989212 | 0.999997914989212 | IRF7/GPAM/CD74 | 3 | FALSE | FALSE |
| robust_up | BP | GO:0001675 | acrosome assembly | 1/1235 | 15/10880 | 0.836106070196234 | 0.999997914989212 | 0.999997914989212 | KIAA0319L | 1 | FALSE | FALSE |
| robust_up | BP | GO:0001829 | trophectodermal cell differentiation | 1/1235 | 15/10880 | 0.836106070196234 | 0.999997914989212 | 0.999997914989212 | CNOT3 | 1 | FALSE | FALSE |

| set | ONTOLOGY | ID | Description | GeneRatio | BgRatio | pvalue | p.adjust | qvalue | geneID | Count | contains_NPPA | contains_NPPB |
|---|---|---|---|---|---|---|---|---|---|---|---|---|
| robust_up | BP | GO:0001991 | regulation of systemic arterial blood pressure by circula | 1/1235 | 15/10880 | 0.836106070196234 | 0.999997914989212 | 0.999997914989212 | MME | 1 | FALSE | FALSE |
| robust_up | BP | GO:0002098 | tRNA wobble uridine modification | 1/1235 | 15/10880 | 0.836106070196234 | 0.999997914989212 | 0.999997914989212 | GTPBP3 | 1 | FALSE | FALSE |
| robust_up | BP | GO:0002888 | positive regulation of myeloid leukocyte mediated immu | 1/1235 | 15/10880 | 0.836106070196234 | 0.999997914989212 | 0.999997914989212 | POMC | 1 | FALSE | FALSE |
| robust_up | BP | GO:0006144 | purine nucleobase metabolic process | 1/1235 | 15/10880 | 0.836106070196234 | 0.999997914989212 | 0.999997914989212 | HPRT1 | 1 | FALSE | FALSE |
| robust_up | BP | GO:0006658 | phosphatidylserine metabolic process | 1/1235 | 15/10880 | 0.836106070196234 | 0.999997914989212 | 0.999997914989212 | SERINC5 | 1 | FALSE | FALSE |
| robust_up | BP | GO:0006857 | oligopeptide transport | 1/1235 | 15/10880 | 0.836106070196234 | 0.999997914989212 | 0.999997914989212 | SLC26A6 | 1 | FALSE | FALSE |
| robust_up | BP | GO:0007063 | regulation of sister chromatid cohesion | 1/1235 | 15/10880 | 0.836106070196234 | 0.999997914989212 | 0.999997914989212 | NAA10 | 1 | FALSE | FALSE |
| robust_up | BP | GO:0007289 | spermatid nucleus differentiation | 1/1235 | 15/10880 | 0.836106070196234 | 0.999997914989212 | 0.999997914989212 | HMGB2 | 1 | FALSE | FALSE |
| robust_up | BP | GO:0007413 | axonal fasciculation | 1/1235 | 15/10880 | 0.836106070196234 | 0.999997914989212 | 0.999997914989212 | SEMA5A | 1 | FALSE | FALSE |
| robust_up | BP | GO:0010447 | response to acidic pH | 1/1235 | 15/10880 | 0.836106070196234 | 0.999997914989212 | 0.999997914989212 | LGMN | 1 | FALSE | FALSE |
| robust_up | BP | GO:0010763 | positive regulation of fibroblast migration | 1/1235 | 15/10880 | 0.836106070196234 | 0.999997914989212 | 0.999997914989212 | PAK1 | 1 | FALSE | FALSE |
| robust_up | BP | GO:0010955 | negative regulation of protein processing | 1/1235 | 15/10880 | 0.836106070196234 | 0.999997914989212 | 0.999997914989212 | SIRT4 | 1 | FALSE | FALSE |
| robust_up | BP | GO:0015810 | aspartate transmembrane transport | 1/1235 | 15/10880 | 0.836106070196234 | 0.999997914989212 | 0.999997914989212 | GFAP | 1 | FALSE | FALSE |
| robust_up | BP | GO:0017121 | plasma membrane phospholipid scrambling | 1/1235 | 15/10880 | 0.836106070196234 | 0.999997914989212 | 0.999997914989212 | SERINC5 | 1 | FALSE | FALSE |
| robust_up | BP | GO:0021533 | cell differentiation in hindbrain | 1/1235 | 15/10880 | 0.836106070196234 | 0.999997914989212 | 0.999997914989212 | TTLL1 | 1 | FALSE | FALSE |
| robust_up | BP | GO:0032926 | negative regulation of activin receptor signaling pathway | 1/1235 | 15/10880 | 0.836106070196234 | 0.999997914989212 | 0.999997914989212 | DAND5 | 1 | FALSE | FALSE |
| robust_up | BP | GO:0033631 | cell-cell adhesion mediated by integrin | 1/1235 | 15/10880 | 0.836106070196234 | 0.999997914989212 | 0.999997914989212 | ITGA4 | 1 | FALSE | FALSE |
| robust_up | BP | GO:0034058 | endosomal vesicle fusion | 1/1235 | 15/10880 | 0.836106070196234 | 0.999997914989212 | 0.999997914989212 | VPS8 | 1 | FALSE | FALSE |
| robust_up | BP | GO:0034104 | negative regulation of tissue remodeling | 1/1235 | 15/10880 | 0.836106070196234 | 0.999997914989212 | 0.999997914989212 | INPP5D | 1 | FALSE | FALSE |
| robust_up | BP | GO:0034162 | toll-like receptor 9 signaling pathway | 1/1235 | 15/10880 | 0.836106070196234 | 0.999997914989212 | 0.999997914989212 | RSAD2 | 1 | FALSE | FALSE |
| robust_up | BP | GO:0035791 | platelet-derived growth factor receptor-beta signaling | 1/1235 | 15/10880 | 0.836106070196234 | 0.999997914989212 | 0.999997914989212 | MYOCD | 1 | FALSE | FALSE |
| robust_up | BP | GO:0035902 | response to immobilization stress | 1/1235 | 15/10880 | 0.836106070196234 | 0.999997914989212 | 0.999997914989212 | PENK | 1 | FALSE | FALSE |
| robust_up | BP | GO:0042634 | regulation of hair cycle | 1/1235 | 15/10880 | 0.836106070196234 | 0.999997914989212 | 0.999997914989212 | TRPV3 | 1 | FALSE | FALSE |
| robust_up | BP | GO:0043171 | peptide catabolic process | 1/1235 | 15/10880 | 0.836106070196234 | 0.999997914989212 | 0.999997914989212 | MME | 1 | FALSE | FALSE |
| robust_up | BP | GO:0045723 | positive regulation of fatty acid biosynthetic process | 1/1235 | 15/10880 | 0.836106070196234 | 0.999997914989212 | 0.999997914989212 | CD74 | 1 | FALSE | FALSE |
| robust_up | BP | GO:0046058 | cAMP metabolic process | 1/1235 | 15/10880 | 0.836106070196234 | 0.999997914989212 | 0.999997914989212 | ADCY7 | 1 | FALSE | FALSE |
| robust_up | BP | GO:0046717 | acid secretion | 1/1235 | 15/10880 | 0.836106070196234 | 0.999997914989212 | 0.999997914989212 | SLC26A6 | 1 | FALSE | FALSE |
| robust_up | BP | GO:0048670 | regulation of collateral sprouting | 1/1235 | 15/10880 | 0.836106070196234 | 0.999997914989212 | 0.999997914989212 | EPHA7 | 1 | FALSE | FALSE |
| robust_up | BP | GO:0050849 | negative regulation of calcium-mediated signaling | 1/1235 | 15/10880 | 0.836106070196234 | 0.999997914989212 | 0.999997914989212 | HOMER2 | 1 | FALSE | FALSE |
| robust_up | BP | GO:0051014 | actin filament severing | 1/1235 | 15/10880 | 0.836106070196234 | 0.999997914989212 | 0.999997914989212 | FMNL1 | 1 | FALSE | FALSE |
| robust_up | BP | GO:0052547 | regulation of peptidase activity | 1/1235 | 15/10880 | 0.836106070196234 | 0.999997914989212 | 0.999997914989212 | GAPDH | 1 | FALSE | FALSE |
| robust_up | BP | GO:0060575 | intestinal epithelial cell differentiation | 1/1235 | 15/10880 | 0.836106070196234 | 0.999997914989212 | 0.999997914989212 | PRDM1 | 1 | FALSE | FALSE |
| robust_up | BP | GO:0061042 | vascular wound healing | 1/1235 | 15/10880 | 0.836106070196234 | 0.999997914989212 | 0.999997914989212 | SMOC2 | 1 | FALSE | FALSE |
| robust_up | BP | GO:0071340 | skeletal muscle acetylcholine-gated channel clustering | 1/1235 | 15/10880 | 0.836106070196234 | 0.999997914989212 | 0.999997914989212 | COLQ | 1 | FALSE | FALSE |
| robust_up | BP | GO:0071816 | tail-anchored membrane protein insertion into ER mem | 1/1235 | 15/10880 | 0.836106070196234 | 0.999997914989212 | 0.999997914989212 | EMC2 | 1 | FALSE | FALSE |
| robust_up | BP | GO:0071895 | odontoblast differentiation | 1/1235 | 15/10880 | 0.836106070196234 | 0.999997914989212 | 0.999997914989212 | IFT80 | 1 | FALSE | FALSE |
| robust_up | BP | GO:0072578 | neurotransmitter-gated ion channel clustering | 1/1235 | 15/10880 | 0.836106070196234 | 0.999997914989212 | 0.999997914989212 | FRRS1L | 1 | FALSE | FALSE |
| robust_up | BP | GO:0106030 | neuron projection fasciculation | 1/1235 | 15/10880 | 0.836106070196234 | 0.999997914989212 | 0.999997914989212 | SEMA5A | 1 | FALSE | FALSE |
| robust_up | BP | GO:0110096 | cellular response to aldehyde | 1/1235 | 15/10880 | 0.836106070196234 | 0.999997914989212 | 0.999997914989212 | ADH5 | 1 | FALSE | FALSE |
| robust_up | BP | GO:0141086 | negative regulation of inflammasome-mediated signalin | 1/1235 | 15/10880 | 0.836106070196234 | 0.999997914989212 | 0.999997914989212 | CARD8 | 1 | FALSE | FALSE |
| robust_up | BP | GO:2000319 | regulation of T-helper 17 cell differentiation | 1/1235 | 15/10880 | 0.836106070196234 | 0.999997914989212 | 0.999997914989212 | LGALS1 | 1 | FALSE | FALSE |
| robust_up | BP | GO:2001259 | positive regulation of cation channel activity | 1/1235 | 15/10880 | 0.836106070196234 | 0.999997914989212 | 0.999997914989212 | CACNB3 | 1 | FALSE | FALSE |
| robust_up | BP | GO:0006487 | protein N-linked glycosylation | 7/1235 | 82/10880 | 0.836944830587788 | 0.999997914989212 | 0.999997914989212 | DPM1/OST4/TUSC3/ALG14/TMEM258/NUDT14/ALG6 | 7 | FALSE | FALSE |
| robust_up | BP | GO:0014896 | muscle hypertrophy | 7/1235 | 82/10880 | 0.836944830587788 | 0.999997914989212 | 0.999997914989212 | RGS2/NPPA/APLN/RGS4/PAK1/HAND2/COL14A1 | 7 | TRUE | FALSE |
| robust_up | BP | GO:0043535 | regulation of blood vessel endothelial cell migration | 7/1235 | 82/10880 | 0.836944830587788 | 0.999997914989212 | 0.999997914989212 | HDAC9/HSPB1/GADD45A/VEGFC/CIB1/MEF2C/PLK2 | 7 | FALSE | FALSE |
| robust_up | BP | GO:0002292 | T cell differentiation involved in immune response | 5/1235 | 61/10880 | 0.837058262900023 | 0.999997914989212 | 0.999997914989212 | SPN/STAT4/SHB/MEN1/LGALS1 | 5 | FALSE | FALSE |
| robust_up | BP | GO:0008033 | tRNA processing | 11/1235 | 123/10880 | 0.839064919573809 | 0.999997914989212 | 0.999997914989212 | SEPSECS/TRUB1/DUS2/GTPBP3/DUS4L/POP5/ADAT2/T | 11 | FALSE | FALSE |
| robust_up | BP | GO:0060048 | cardiac muscle contraction | 11/1235 | 123/10880 | 0.839064919573809 | 0.999997914989212 | 0.999997914989212 | SCN2B/RGS2/NPPA/MYL2/TNNI3/TNNI1/SUMO1/NOS1/ | 11 | TRUE | FALSE |
| robust_up | BP | GO:0006413 | translational initiation | 13/1235 | 143/10880 | 0.839217282144215 | 0.999997914989212 | 0.999997914989212 | HSPB1/IMPACT/FBXO4/EIF2D/DENR/KHDRBS1/EIF4A2 | 13 | FALSE | FALSE |
| robust_up | BP | GO:0046165 | alcohol biosynthetic process | 10/1235 | 113/10880 | 0.83965145004976 | 0.999997914989212 | 0.999997914989212 | APOA1/CLCN2/PCBD2/FGF1/QDPR/CYP2R1/MSMO1/AR | 10 | FALSE | FALSE |
| robust_up | BP | GO:0099175 | regulation of postsynapse organization | 10/1235 | 113/10880 | 0.83965145004976 | 0.999997914989212 | 0.999997914989212 | CAMK2B/IL1RAP/MAPRE3/SLC30A1/KIF1A/SRCIN1/EPH | 10 | FALSE | FALSE |
| robust_up | BP | GO:0019693 | ribose phosphate metabolic process | 28/1235 | 289/10880 | 0.840771956759136 | 0.999997914989212 | 0.999997914989212 | NPPA/HPRT1/BPNT1/NDUFB8/NDUFV3/NMNAT1/XPO4/ | 28 | TRUE | FALSE |
| robust_up | BP | GO:0006359 | regulation of transcription by RNA polymerase III | 2/1235 | 28/10880 | 0.843239811259056 | 0.999997914989212 | 0.999997914989212 | BRF2/INHBA | 2 | FALSE | FALSE |
| robust_up | BP | GO:0007157 | heterophilic cell-cell adhesion via plasma membrane cel | 2/1235 | 28/10880 | 0.843239811259056 | 0.999997914989212 | 0.999997914989212 | SELL/JAML | 2 | FALSE | FALSE |
| robust_up | BP | GO:0009187 | cyclic nucleotide metabolic process | 2/1235 | 28/10880 | 0.843239811259056 | 0.999997914989212 | 0.999997914989212 | NPPA/ADCY7 | 2 | TRUE | FALSE |
| robust_up | BP | GO:0010837 | regulation of keratinocyte proliferation | 2/1235 | 28/10880 | 0.843239811259056 | 0.999997914989212 | 0.999997914989212 | MDK/IFT80 | 2 | FALSE | FALSE |
| robust_up | BP | GO:0016486 | peptide hormone processing | 2/1235 | 28/10880 | 0.843239811259056 | 0.999997914989212 | 0.999997914989212 | MME/DISP1 | 2 | FALSE | FALSE |
| robust_up | BP | GO:0021587 | cerebellum morphogenesis | 2/1235 | 28/10880 | 0.843239811259056 | 0.999997914989212 | 0.999997914989212 | TTLL1/COQ8B | 2 | FALSE | FALSE |
| robust_up | BP | GO:0030947 | regulation of vascular endothelial growth factor recepto | 2/1235 | 28/10880 | 0.843239811259056 | 0.999997914989212 | 0.999997914989212 | PDCD6/VEGFC | 2 | FALSE | FALSE |
| robust_up | BP | GO:0031577 | spindle checkpoint signaling | 2/1235 | 28/10880 | 0.843239811259056 | 0.999997914989212 | 0.999997914989212 | MAD2L1/CCNB1 | 2 | FALSE | FALSE |
| robust_up | BP | GO:0032872 | regulation of stress-activated MAPK cascade | 2/1235 | 28/10880 | 0.843239811259056 | 0.999997914989212 | 0.999997914989212 | MID1/NOD1 | 2 | FALSE | FALSE |
| robust_up | BP | GO:0033028 | myeloid cell apoptotic process | 2/1235 | 28/10880 | 0.843239811259056 | 0.999997914989212 | 0.999997914989212 | IRF7/MEF2C | 2 | FALSE | FALSE |

| set | ONTOLOGY | ID | Description | GeneRatio | BgRatio | pvalue | p.adjust | qvalue | geneID | Count | contains_NPPA | contains_NPPB |
|---|---|---|---|---|---|---|---|---|---|---|---|---|
| robust_up | BP | GO:0035176 | social behavior | 2/1235 | 28/10880 | 0.843239811259056 | 0.999997914989212 | 0.999997914989212 | EXT1/ATXN1 | 2 | FALSE | FALSE |
| robust_up | BP | GO:0045922 | negative regulation of fatty acid metabolic process | 2/1235 | 28/10880 | 0.843239811259056 | 0.999997914989212 | 0.999997914989212 | FMO4/SIRT4 | 2 | FALSE | FALSE |
| robust_up | BP | GO:0048483 | autonomic nervous system development | 2/1235 | 28/10880 | 0.843239811259056 | 0.999997914989212 | 0.999997914989212 | HAND2/GFRA3 | 2 | FALSE | FALSE |
| robust_up | BP | GO:0050691 | regulation of defense response to virus by host | 2/1235 | 28/10880 | 0.843239811259056 | 0.999997914989212 | 0.999997914989212 | TRIM22/PARP9 | 2 | FALSE | FALSE |
| robust_up | BP | GO:0051894 | positive regulation of focal adhesion assembly | 2/1235 | 28/10880 | 0.843239811259056 | 0.999997914989212 | 0.999997914989212 | THY1/COL16A1 | 2 | FALSE | FALSE |
| robust_up | BP | GO:1902253 | regulation of intrinsic apoptotic signaling pathway by p5 | 2/1235 | 28/10880 | 0.843239811259056 | 0.999997914989212 | 0.999997914989212 | ARMC10/CD74 | 2 | FALSE | FALSE |
| robust_up | BP | GO:1902547 | regulation of cellular response to vascular endothelial g | 2/1235 | 28/10880 | 0.843239811259056 | 0.999997914989212 | 0.999997914989212 | SMOC2/TSPAN32 | 2 | FALSE | FALSE |
| robust_up | BP | GO:1902745 | positive regulation of lamellipodium organization | 2/1235 | 28/10880 | 0.843239811259056 | 0.999997914989212 | 0.999997914989212 | FSCN1/ENPP2 | 2 | FALSE | FALSE |
| robust_up | BP | GO:0000375 | RNA splicing, via transesterification reactions | 27/1235 | 280/10880 | 0.843653659805747 | 0.999997914989212 | 0.999997914989212 | SCAF11/PPIE/SNRPB2/LSM7/SF3B6/PPWD1/DDX39B/P | 27 | FALSE | FALSE |
| robust_up | BP | GO:1902115 | regulation of organelle assembly | 18/1235 | 193/10880 | 0.843973626489412 | 0.999997914989212 | 0.999997914989212 | LIMK2/IL1RAP/DYNC2LI1/KIF24/KCTD17/ODF2L/WRAP7 | 18 | FALSE | FALSE |
| robust_up | BP | GO:0051656 | establishment of organelle localization | 30/1235 | 309/10880 | 0.84511368332708 | 0.999997914989212 | 0.999997914989212 | TSPAN9/KIF13A/CADPS/SKA2/TRAPPC2/KLHL12/BICD1 | 30 | FALSE | FALSE |
| robust_up | BP | GO:0031016 | pancreas development | 4/1235 | 51/10880 | 0.84588437588742 | 0.999997914989212 | 0.999997914989212 | CCDC40/WLS/BAK1/NPHP3 | 4 | FALSE | FALSE |
| robust_up | BP | GO:0003014 | renal system process | 7/1235 | 83/10880 | 0.845915537553155 | 0.999997914989212 | 0.999997914989212 | PRKACB/MAGED2/ABCG2/RBX1/CLCNKB/PRKRIP1/LGM | 7 | FALSE | FALSE |
| robust_up | BP | GO:0022037 | metencephalon development | 7/1235 | 83/10880 | 0.845915537553155 | 0.999997914989212 | 0.999997914989212 | TTLL1/HNRNPD/PAK1/MDK/SEZ6L/COQ8B/UQCRQ | 7 | FALSE | FALSE |
| robust_up | BP | GO:0061572 | actin filament bundle organization | 12/1235 | 134/10880 | 0.846089593092432 | 0.999997914989212 | 0.999997914989212 | APOA1/FHOD3/TTC8/EVL/LIMD2/PAK1/STMN1/PHLDB2 | 12 | FALSE | FALSE |
| robust_up | BP | GO:1900180 | regulation of protein localization to nucleus | 12/1235 | 134/10880 | 0.846089593092432 | 0.999997914989212 | 0.999997914989212 | MDFIC/MAGED1/FBXO4/PKIA/SUMO1/LIMK2/PARP9/SE | 12 | FALSE | FALSE |
| robust_up | BP | GO:0032944 | regulation of mononuclear cell proliferation | 13/1235 | 144/10880 | 0.846111418383535 | 0.999997914989212 | 0.999997914989212 | TNFRSF4/SPN/INPP5D/PTPRC/TSPAN32/CCDC88B/GNR | 13 | FALSE | FALSE |
| robust_up | BP | GO:0010038 | response to metal ion | 23/1235 | 242/10880 | 0.846242285772534 | 0.999997914989212 | 0.999997914989212 | ANXA7/CCND1/FECH/SUMO1/MNAT1/DLG2/HNRNPD/P | 23 | FALSE | FALSE |
| robust_up | BP | GO:0051235 | maintenance of location | 15/1235 | 164/10880 | 0.847028113239887 | 0.999997914989212 | 0.999997914989212 | BAX/SORL1/THY1/CXCL9/PTPRC/GHITM/HDAC3/SPOUT | 15 | FALSE | FALSE |
| robust_up | BP | GO:0007492 | endoderm development | 5/1235 | 62/10880 | 0.84729636428361 | 0.999997914989212 | 0.999997914989212 | EXT1/ITGA4/COL7A1/MMP15/INHBA | 5 | FALSE | FALSE |
| robust_up | BP | GO:0044091 | membrane biogenesis | 5/1235 | 62/10880 | 0.84729636428361 | 0.999997914989212 | 0.999997914989212 | PEX19/REEP4/HDAC3/NSFL1C/UBE2I | 5 | FALSE | FALSE |
| robust_up | BP | GO:0098659 | inorganic cation import across plasma membrane | 5/1235 | 62/10880 | 0.84729636428361 | 0.999997914989212 | 0.999997914989212 | TRPV3/SLC9A5/SLC30A1/KCNJ3/ATP1A3 | 5 | FALSE | FALSE |
| robust_up | BP | GO:0099587 | inorganic ion import across plasma membrane | 5/1235 | 62/10880 | 0.84729636428361 | 0.999997914989212 | 0.999997914989212 | TRPV3/SLC9A5/SLC30A1/KCNJ3/ATP1A3 | 5 | FALSE | FALSE |
| robust_up | BP | GO:1901222 | regulation of non-canonical NF-kappaB signal transducti | 5/1235 | 62/10880 | 0.84729636428361 | 0.999997914989212 | 0.999997914989212 | ZNF268/AGO1/NOL3/NDUFC2/NOD1 | 5 | FALSE | FALSE |
| robust_up | BP | GO:0001825 | blastocyst formation | 3/1235 | 40/10880 | 0.84786560504804 | 0.999997914989212 | 0.999997914989212 | SF3B6/NLE1/CNOT3 | 3 | FALSE | FALSE |
| robust_up | BP | GO:0034405 | response to fluid shear stress | 3/1235 | 40/10880 | 0.84786560504804 | 0.999997914989212 | 0.999997914989212 | PRKACB/HDAC3/MEF2C | 3 | FALSE | FALSE |
| robust_up | BP | GO:0038093 | Fc receptor signaling pathway | 3/1235 | 40/10880 | 0.84786560504804 | 0.999997914989212 | 0.999997914989212 | MAPK10/PAK1/KIT | 3 | FALSE | FALSE |
| robust_up | BP | GO:0045214 | sarcomere organization | 3/1235 | 40/10880 | 0.84786560504804 | 0.999997914989212 | 0.999997914989212 | FHOD3/MYOM2/TNNT3 | 3 | FALSE | FALSE |
| robust_up | BP | GO:0048286 | lung alveolus development | 3/1235 | 40/10880 | 0.84786560504804 | 0.999997914989212 | 0.999997914989212 | MYOCD/ATXN1/ITGB6 | 3 | FALSE | FALSE |
| robust_up | BP | GO:0051306 | mitotic sister chromatid separation | 3/1235 | 40/10880 | 0.84786560504804 | 0.999997914989212 | 0.999997914989212 | MAD2L1/CDC23/CCNB1 | 3 | FALSE | FALSE |
| robust_up | BP | GO:0071320 | cellular response to cAMP | 3/1235 | 40/10880 | 0.84786560504804 | 0.999997914989212 | 0.999997914989212 | PENK/SLC26A6/SRD5A1 | 3 | FALSE | FALSE |
| robust_up | BP | GO:0072599 | establishment of protein localization to endoplasmic ret | 3/1235 | 40/10880 | 0.84786560504804 | 0.999997914989212 | 0.999997914989212 | SEC61A2/SPCS1/TRAM1L1 | 3 | FALSE | FALSE |
| robust_up | BP | GO:0090114 | COPII-coated vesicle budding | 3/1235 | 40/10880 | 0.84786560504804 | 0.999997914989212 | 0.999997914989212 | TRAPPC2/KLHL12/PDCD6 | 3 | FALSE | FALSE |
| robust_up | BP | GO:1902041 | regulation of extrinsic apoptotic signaling pathway via | 3/1235 | 40/10880 | 0.84786560504804 | 0.999997914989212 | 0.999997914989212 | TMC8/ARHGEF2/HMGB2 | 3 | FALSE | FALSE |
| robust_up | BP | GO:0040008 | regulation of growth | 43/1235 | 433/10880 | 0.848443740141512 | 0.999997914989212 | 0.999997914989212 | SEMA5A/MYOCD/RGS2/NPPA/COLQ/MYL2/DNPH1/CCD | 43 | TRUE | FALSE |
| robust_up | BP | GO:1903039 | positive regulation of leukocyte cell-cell adhesion | 17/1235 | 184/10880 | 0.848767400587755 | 0.999997914989212 | 0.999997914989212 | THY1/SPN/ADAM8/ITGA4/PTPRC/MDK/B2M/CCDC88B/ | 17 | FALSE | FALSE |
| robust_up | BP | GO:0001890 | placenta development | 9/1235 | 104/10880 | 0.848803404067836 | 0.999997914989212 | 0.999997914989212 | MME/PRDM1/SOD1/PRDX3/HTRA1/PTN/CASP8/PCDH12 | 9 | FALSE | FALSE |
| robust_up | BP | GO:0010811 | positive regulation of cell-substrate adhesion | 9/1235 | 104/10880 | 0.848803404067836 | 0.999997914989212 | 0.999997914989212 | HSD17B12/APOA1/THY1/COL16A1/C1QBP/MDK/EFEMP | 9 | FALSE | FALSE |
| robust_up | BP | GO:0022604 | regulation of cell morphogenesis | 18/1235 | 194/10880 | 0.849854891226435 | 0.999997914989212 | 0.999997914989212 | CAMK2B/HPN/GAS2/RHOBTB1/PLXNC1/FGD1/AGO4/MA | 18 | FALSE | FALSE |
| robust_up | BP | GO:0046434 | organophosphate catabolic process | 18/1235 | 194/10880 | 0.849854891226435 | 0.999997914989212 | 0.999997914989212 | GPCPD1/UNG/HPRT1/DNPH1/XPO4/PFKL/TYMP/NT5M/ | 18 | FALSE | FALSE |
| robust_up | BP | GO:0001510 | RNA methylation | 6/1235 | 73/10880 | 0.8504348136473 | 0.999997914989212 | 0.999997914989212 | GTPBP3/ZCCHC4/TFB1M/SPOUT1/MRM2/TRMT10A | 6 | FALSE | FALSE |
| robust_up | BP | GO:0016441 | post-transcriptional gene silencing | 6/1235 | 73/10880 | 0.8504348136473 | 0.999997914989212 | 0.999997914989212 | TRUB1/AGO4/MIR34AHG/AGO1/RBX1/MAEL | 6 | FALSE | FALSE |
| robust_up | BP | GO:0021761 | limbic system development | 6/1235 | 73/10880 | 0.8504348136473 | 0.999997914989212 | 0.999997914989212 | BAX/BBS2/ATAT1/MDK/UQCRQ/SRD5A1 | 6 | FALSE | FALSE |
| robust_up | BP | GO:0042471 | ear morphogenesis | 6/1235 | 73/10880 | 0.8504348136473 | 0.999997914989212 | 0.999997914989212 | HPN/BLOC1S5/SOD1/FZD2/SLITRK6/CTHRC1 | 6 | FALSE | FALSE |
| robust_up | BP | GO:0048534 | hematopoietic or lymphoid organ development | 6/1235 | 73/10880 | 0.8504348136473 | 0.999997914989212 | 0.999997914989212 | LRRC17/PTPRC/SOD1/COA5/HAND2/FLVCR1 | 6 | FALSE | FALSE |
| robust_up | BP | GO:1901879 | regulation of protein depolymerization | 6/1235 | 73/10880 | 0.8504348136473 | 0.999997914989212 | 0.999997914989212 | SEMA5A/MID1/CIB1/ARHGEF2/BBOF1/SPECC1L | 6 | FALSE | FALSE |
| robust_up | BP | GO:0050863 | regulation of T cell activation | 23/1235 | 243/10880 | 0.851486795278365 | 0.999997914989212 | 0.999997914989212 | THY1/SPN/TCF7/PRDM1/ADAM8/PTPRC/TSPAN32/MDK | 23 | FALSE | FALSE |
| robust_up | BP | GO:0000280 | nuclear division | 26/1235 | 272/10880 | 0.851635809976978 | 0.999997914989212 | 0.999997914989212 | MZT1/SKA2/TOM1L2/EML4/MYBL1/MAD2L1/CCDC8/RE | 26 | FALSE | FALSE |
| robust_up | BP | GO:0009451 | RNA modification | 13/1235 | 145/10880 | 0.852776248235272 | 0.999997914989212 | 0.999997914989212 | SEPSECS/TRUB1/DUS2/GTPBP3/ZCCHC4/DUS4L/ADAT | 13 | FALSE | FALSE |
| robust_up | BP | GO:0098742 | cell-cell adhesion via plasma-membrane adhesion molec | 14/1235 | 155/10880 | 0.85289724523262 | 0.999997914989212 | 0.999997914989212 | SELL/JAML/APOA1/IL1RAP/PCDHB14/TENM4/PCDHB1 | 14 | FALSE | FALSE |
| robust_up | BP | GO:1901292 | nucleoside phosphate catabolic process | 14/1235 | 155/10880 | 0.85289724523262 | 0.999997914989212 | 0.999997914989212 | UNG/HPRT1/DNPH1/XPO4/PFKL/TYMP/NT5M/GAPDH/U | 14 | FALSE | FALSE |
| robust_up | BP | GO:0000070 | mitotic sister chromatid segregation | 12/1235 | 135/10880 | 0.852978504582321 | 0.999997914989212 | 0.999997914989212 | MZT1/SKA2/EML4/MAD2L1/KIF22/CDC23/WRAP73/CEP | 12 | FALSE | FALSE |
| robust_up | BP | GO:0071356 | cellular response to tumor necrosis factor | 15/1235 | 165/10880 | 0.853280390456866 | 0.999997914989212 | 0.999997914989212 | EXT1/APOA1/ZNF268/TNFRSF4/EDA2R/GBP1/CCDC3/NO | 15 | FALSE | FALSE |
| robust_up | BP | GO:2001236 | regulation of extrinsic apoptotic signaling pathway | 11/1235 | 125/10880 | 0.853582506224176 | 0.999997914989212 | 0.999997914989212 | UNC5B/PTPRC/IFI6/ITM2C/NOL3/INHBA/TRAF2/TMC8/ | 11 | FALSE | FALSE |
| robust_up | BP | GO:0001894 | tissue homeostasis | 16/1235 | 175/10880 | 0.853877469885777 | 0.999997914989212 | 0.999997914989212 | JAM3/NCDN/BAX/EXT1/BBS10/BBS2/ADAM8/INPP5D/R | 16 | FALSE | FALSE |
| robust_up | BP | GO:0060249 | anatomical structure homeostasis | 16/1235 | 175/10880 | 0.853877469885777 | 0.999997914989212 | 0.999997914989212 | JAM3/NCDN/BAX/EXT1/BBS10/BBS2/ADAM8/INPP5D/R | 16 | FALSE | FALSE |
| robust_up | BP | GO:0032007 | negative regulation of TOR signaling | 7/1235 | 84/10880 | 0.854485471819387 | 0.999997914989212 | 0.999997914989212 | PRKACB/PDCD6/SESN2/PRMT1/RBX1/USP4/UBE2D1 | 7 | FALSE | FALSE |
| robust_up | BP | GO:0001845 | phagolysosome assembly | 1/1235 | 16/10880 | 0.854735522870661 | 0.999997914989212 | 0.999997914989212 | VIPAS39 | 1 | FALSE | FALSE |
| robust_up | BP | GO:0002070 | epithelial cell maturation | 1/1235 | 16/10880 | 0.854735522870661 | 0.999997914989212 | 0.999997914989212 | TMEM79 | 1 | FALSE | FALSE |
| robust_up | BP | GO:0002507 | tolerance induction | 1/1235 | 16/10880 | 0.854735522870661 | 0.999997914989212 | 0.999997914989212 | HLA-B | 1 | FALSE | FALSE |
| robust_up | BP | GO:0003091 | renal water homeostasis | 1/1235 | 16/10880 | 0.854735522870661 | 0.999997914989212 | 0.999997914989212 | PRKACB | 1 | FALSE | FALSE |
| robust_up | BP | GO:0003156 | regulation of animal organ formation | 1/1235 | 16/10880 | 0.854735522870661 | 0.999997914989212 | 0.999997914989212 | FGF1 | 1 | FALSE | FALSE |

| set | ONTOLOGY | ID | Description | GeneRatio | BgRatio | pvalue | p.adjust | qvalue | geneID | Count | contains_NPPA | contains_NPPB |
|---|---|---|---|---|---|---|---|---|---|---|---|---|
| robust_up | BP | GO:0006044 | N-acetylglucosamine metabolic process | 1/1235 | 16/10880 | 0.854735522870661 | 0.999997914989212 | 0.999997914989212 | GNPDA1 | 1 | FALSE | FALSE |
| robust_up | BP | GO:0006691 | leukotriene metabolic process | 1/1235 | 16/10880 | 0.854735522870661 | 0.999997914989212 | 0.999997914989212 | MGST3 | 1 | FALSE | FALSE |
| robust_up | BP | GO:0007000 | nucleolus organization | 1/1235 | 16/10880 | 0.854735522870661 | 0.999997914989212 | 0.999997914989212 | ACTR6 | 1 | FALSE | FALSE |
| robust_up | BP | GO:0007263 | nitric oxide mediated signal transduction | 1/1235 | 16/10880 | 0.854735522870661 | 0.999997914989212 | 0.999997914989212 | NOS1 | 1 | FALSE | FALSE |
| robust_up | BP | GO:0009067 | aspartate family amino acid biosynthetic process | 1/1235 | 16/10880 | 0.854735522870661 | 0.999997914989212 | 0.999997914989212 | MTAP | 1 | FALSE | FALSE |
| robust_up | BP | GO:0009168 | purine ribonucleoside monophosphate biosynthetic proc | 1/1235 | 16/10880 | 0.854735522870661 | 0.999997914989212 | 0.999997914989212 | HPRT1 | 1 | FALSE | FALSE |
| robust_up | BP | GO:0010288 | response to lead ion | 1/1235 | 16/10880 | 0.854735522870661 | 0.999997914989212 | 0.999997914989212 | FECH | 1 | FALSE | FALSE |
| robust_up | BP | GO:0010755 | regulation of plasminogen activation | 1/1235 | 16/10880 | 0.854735522870661 | 0.999997914989212 | 0.999997914989212 | HPN | 1 | FALSE | FALSE |
| robust_up | BP | GO:0010839 | negative regulation of keratinocyte proliferation | 1/1235 | 16/10880 | 0.854735522870661 | 0.999997914989212 | 0.999997914989212 | IFT80 | 1 | FALSE | FALSE |
| robust_up | BP | GO:0015872 | dopamine transport | 1/1235 | 16/10880 | 0.854735522870661 | 0.999997914989212 | 0.999997914989212 | SNCA | 1 | FALSE | FALSE |
| robust_up | BP | GO:0016075 | rRNA catabolic process | 1/1235 | 16/10880 | 0.854735522870661 | 0.999997914989212 | 0.999997914989212 | SLFN13 | 1 | FALSE | FALSE |
| robust_up | BP | GO:0019731 | antibacterial humoral response | 1/1235 | 16/10880 | 0.854735522870661 | 0.999997914989212 | 0.999997914989212 | B2M | 1 | FALSE | FALSE |
| robust_up | BP | GO:0021819 | layer formation in cerebral cortex | 1/1235 | 16/10880 | 0.854735522870661 | 0.999997914989212 | 0.999997914989212 | MBOAT7 | 1 | FALSE | FALSE |
| robust_up | BP | GO:0030812 | negative regulation of nucleotide catabolic process | 1/1235 | 16/10880 | 0.854735522870661 | 0.999997914989212 | 0.999997914989212 | IER3 | 1 | FALSE | FALSE |
| robust_up | BP | GO:0031365 | N-terminal protein amino acid modification | 1/1235 | 16/10880 | 0.854735522870661 | 0.999997914989212 | 0.999997914989212 | NAA10 | 1 | FALSE | FALSE |
| robust_up | BP | GO:0032413 | negative regulation of ion transmembrane transporter a | 1/1235 | 16/10880 | 0.854735522870661 | 0.999997914989212 | 0.999997914989212 | SUMO1 | 1 | FALSE | FALSE |
| robust_up | BP | GO:0033122 | negative regulation of purine nucleotide catabolic proce | 1/1235 | 16/10880 | 0.854735522870661 | 0.999997914989212 | 0.999997914989212 | IER3 | 1 | FALSE | FALSE |
| robust_up | BP | GO:0033194 | response to hydroperoxide | 1/1235 | 16/10880 | 0.854735522870661 | 0.999997914989212 | 0.999997914989212 | TP53INP1 | 1 | FALSE | FALSE |
| robust_up | BP | GO:0034727 | piecemeal microautophagy of the nucleus | 1/1235 | 16/10880 | 0.854735522870661 | 0.999997914989212 | 0.999997914989212 | ATG4C | 1 | FALSE | FALSE |
| robust_up | BP | GO:0035332 | positive regulation of hippo signaling | 1/1235 | 16/10880 | 0.854735522870661 | 0.999997914989212 | 0.999997914989212 | ARRDC3 | 1 | FALSE | FALSE |
| robust_up | BP | GO:0035855 | megakaryocyte development | 1/1235 | 16/10880 | 0.854735522870661 | 0.999997914989212 | 0.999997914989212 | KIT | 1 | FALSE | FALSE |
| robust_up | BP | GO:0035973 | aggrephagy | 1/1235 | 16/10880 | 0.854735522870661 | 0.999997914989212 | 0.999997914989212 | ATG4C | 1 | FALSE | FALSE |
| robust_up | BP | GO:0040037 | negative regulation of fibroblast growth factor receptor | 1/1235 | 16/10880 | 0.854735522870661 | 0.999997914989212 | 0.999997914989212 | APLN | 1 | FALSE | FALSE |
| robust_up | BP | GO:0043249 | erythrocyte maturation | 1/1235 | 16/10880 | 0.854735522870661 | 0.999997914989212 | 0.999997914989212 | FLVCR1 | 1 | FALSE | FALSE |
| robust_up | BP | GO:0043371 | negative regulation of CD4-positive, alpha-beta T cell dif | 1/1235 | 16/10880 | 0.854735522870661 | 0.999997914989212 | 0.999997914989212 | LGALS1 | 1 | FALSE | FALSE |
| robust_up | BP | GO:0043567 | regulation of insulin-like growth factor receptor signali | 1/1235 | 16/10880 | 0.854735522870661 | 0.999997914989212 | 0.999997914989212 | ATXN1 | 1 | FALSE | FALSE |
| robust_up | BP | GO:0044314 | protein K27-linked ubiquitination | 1/1235 | 16/10880 | 0.854735522870661 | 0.999997914989212 | 0.999997914989212 | UBL7 | 1 | FALSE | FALSE |
| robust_up | BP | GO:0045820 | negative regulation of glycolytic process | 1/1235 | 16/10880 | 0.854735522870661 | 0.999997914989212 | 0.999997914989212 | IER3 | 1 | FALSE | FALSE |
| robust_up | BP | GO:0048596 | embryonic camera-type eye morphogenesis | 1/1235 | 16/10880 | 0.854735522870661 | 0.999997914989212 | 0.999997914989212 | KDM2B | 1 | FALSE | FALSE |
| robust_up | BP | GO:0048710 | regulation of astrocyte differentiation | 1/1235 | 16/10880 | 0.854735522870661 | 0.999997914989212 | 0.999997914989212 | BIN1 | 1 | FALSE | FALSE |
| robust_up | BP | GO:0050433 | regulation of catecholamine secretion | 1/1235 | 16/10880 | 0.854735522870661 | 0.999997914989212 | 0.999997914989212 | SNCA | 1 | FALSE | FALSE |
| robust_up | BP | GO:0055119 | relaxation of cardiac muscle | 1/1235 | 16/10880 | 0.854735522870661 | 0.999997914989212 | 0.999997914989212 | RGS2 | 1 | FALSE | FALSE |
| robust_up | BP | GO:0060008 | Sertoli cell differentiation | 1/1235 | 16/10880 | 0.854735522870661 | 0.999997914989212 | 0.999997914989212 | INHBA | 1 | FALSE | FALSE |
| robust_up | BP | GO:0060795 | cell fate commitment involved in formation of primary g | 1/1235 | 16/10880 | 0.854735522870661 | 0.999997914989212 | 0.999997914989212 | FZD7 | 1 | FALSE | FALSE |
| robust_up | BP | GO:0070206 | protein trimerization | 1/1235 | 16/10880 | 0.854735522870661 | 0.999997914989212 | 0.999997914989212 | CD74 | 1 | FALSE | FALSE |
| robust_up | BP | GO:0070233 | negative regulation of T cell apoptotic process | 1/1235 | 16/10880 | 0.854735522870661 | 0.999997914989212 | 0.999997914989212 | GPAM | 1 | FALSE | FALSE |
| robust_up | BP | GO:0072350 | tricarboxylic acid metabolic process | 1/1235 | 16/10880 | 0.854735522870661 | 0.999997914989212 | 0.999997914989212 | SIRT4 | 1 | FALSE | FALSE |
| robust_up | BP | GO:0090335 | regulation of brown fat cell differentiation | 1/1235 | 16/10880 | 0.854735522870661 | 0.999997914989212 | 0.999997914989212 | NAPEPLD | 1 | FALSE | FALSE |
| robust_up | BP | GO:0097066 | response to thyroid hormone | 1/1235 | 16/10880 | 0.854735522870661 | 0.999997914989212 | 0.999997914989212 | HPN | 1 | FALSE | FALSE |
| robust_up | BP | GO:0097494 | regulation of vesicle size | 1/1235 | 16/10880 | 0.854735522870661 | 0.999997914989212 | 0.999997914989212 | BORCS7 | 1 | FALSE | FALSE |
| robust_up | BP | GO:0097623 | potassium ion export across plasma membrane | 1/1235 | 16/10880 | 0.854735522870661 | 0.999997914989212 | 0.999997914989212 | NPPA | 1 | TRUE | FALSE |
| robust_up | BP | GO:0098696 | regulation of neurotransmitter receptor localization to | 1/1235 | 16/10880 | 0.854735522870661 | 0.999997914989212 | 0.999997914989212 | CACNA2D2 | 1 | FALSE | FALSE |
| robust_up | BP | GO:0098703 | calcium ion import across plasma membrane | 1/1235 | 16/10880 | 0.854735522870661 | 0.999997914989212 | 0.999997914989212 | TRPV3 | 1 | FALSE | FALSE |
| robust_up | BP | GO:0098719 | sodium ion import across plasma membrane | 1/1235 | 16/10880 | 0.854735522870661 | 0.999997914989212 | 0.999997914989212 | SLC9A5 | 1 | FALSE | FALSE |
| robust_up | BP | GO:0110075 | regulation of ferroptosis | 1/1235 | 16/10880 | 0.854735522870661 | 0.999997914989212 | 0.999997914989212 | HDAC3 | 1 | FALSE | FALSE |
| robust_up | BP | GO:1902004 | positive regulation of amyloid-beta formation | 1/1235 | 16/10880 | 0.854735522870661 | 0.999997914989212 | 0.999997914989212 | CLU | 1 | FALSE | FALSE |
| robust_up | BP | GO:1902074 | response to salt | 1/1235 | 16/10880 | 0.854735522870661 | 0.999997914989212 | 0.999997914989212 | HNRNPD | 1 | FALSE | FALSE |
| robust_up | BP | GO:1902656 | calcium ion import into cytosol | 1/1235 | 16/10880 | 0.854735522870661 | 0.999997914989212 | 0.999997914989212 | TRPV3 | 1 | FALSE | FALSE |
| robust_up | BP | GO:1903232 | melanosome assembly | 1/1235 | 16/10880 | 0.854735522870661 | 0.999997914989212 | 0.999997914989212 | HPS4 | 1 | FALSE | FALSE |
| robust_up | BP | GO:1903318 | negative regulation of protein maturation | 1/1235 | 16/10880 | 0.854735522870661 | 0.999997914989212 | 0.999997914989212 | SIRT4 | 1 | FALSE | FALSE |
| robust_up | BP | GO:1903376 | regulation of oxidative stress-induced neuron intrinsic a | 1/1235 | 16/10880 | 0.854735522870661 | 0.999997914989212 | 0.999997914989212 | FZD1 | 1 | FALSE | FALSE |
| robust_up | BP | GO:1903909 | regulation of receptor clustering | 1/1235 | 16/10880 | 0.854735522870661 | 0.999997914989212 | 0.999997914989212 | FRRS1L | 1 | FALSE | FALSE |
| robust_up | BP | GO:2000269 | regulation of fibroblast apoptotic process | 1/1235 | 16/10880 | 0.854735522870661 | 0.999997914989212 | 0.999997914989212 | BBC3 | 1 | FALSE | FALSE |
| robust_up | BP | GO:0008203 | cholesterol metabolic process | 9/1235 | 105/10880 | 0.856438895268158 | 0.999997914989212 | 0.999997914989212 | APOA1/FECH/NR0B2/CYP11A1/FGF1/MSMO1/LMF1/AR | 9 | FALSE | FALSE |
| robust_up | BP | GO:0046824 | positive regulation of nucleocytoplasmic transport | 4/1235 | 52/10880 | 0.856527858067419 | 0.999997914989212 | 0.999997914989212 | XPO4/HDAC3/KHDRBS1/DMAP1 | 4 | FALSE | FALSE |
| robust_up | BP | GO:0046928 | regulation of neurotransmitter secretion | 4/1235 | 52/10880 | 0.856527858067419 | 0.999997914989212 | 0.999997914989212 | SLC30A1/CAMK2A/MEF2C/SNCA | 4 | FALSE | FALSE |
| robust_up | BP | GO:0014823 | response to activity | 5/1235 | 63/10880 | 0.856996195337986 | 0.999997914989212 | 0.999997914989212 | RNF170/BNIP1/CRY2/SRD5A1/ITGA2 | 5 | FALSE | FALSE |
| robust_up | BP | GO:0051899 | membrane depolarization | 5/1235 | 63/10880 | 0.856996195337986 | 0.999997914989212 | 0.999997914989212 | SCN2B/CLCN2/IFI6/B2M/TBX5 | 5 | FALSE | FALSE |
| robust_up | BP | GO:0072666 | establishment of protein localization to vacuole | 5/1235 | 63/10880 | 0.856996195337986 | 0.999997914989212 | 0.999997914989212 | SORL1/NAGPA/VPS8/CLU/GGA3 | 5 | FALSE | FALSE |
| robust_up | BP | GO:0072676 | lymphocyte migration | 5/1235 | 63/10880 | 0.856996195337986 | 0.999997914989212 | 0.999997914989212 | EXT1/SPN/ADAM8/ITGA4/HSD3B7 | 5 | FALSE | FALSE |
| robust_up | BP | GO:1990928 | response to amino acid starvation | 5/1235 | 63/10880 | 0.856996195337986 | 0.999997914989212 | 0.999997914989212 | IMPACT/SESN2/PRMT1/RBX1/TFEB | 5 | FALSE | FALSE |
| robust_up | BP | GO:0006654 | phosphatidic acid biosynthetic process | 2/1235 | 29/10880 | 0.857186256426589 | 0.999997914989212 | 0.999997914989212 | DGKE/GPAM | 2 | FALSE | FALSE |

| set | ONTOLOGY | ID | Description | GeneRatio | BgRatio | pvalue | p.adjust | qvalue | geneID | Count | contains_NPPA | contains_NPPB |
| --- | --- | --- | --- | --- | --- | --- | --- | --- | --- | --- | --- | --- |
| robust_up | BP | GO:0006956 | complement activation | 2/1235 | 29/10880 | 0.857186256426589 | 0.999997914989212 | 0.999997914989212 | C1QBP/CLU | 2 | FALSE | FALSE |
| robust_up | BP | GO:0010882 | regulation of cardiac muscle contraction by calcium ion s | 2/1235 | 29/10880 | 0.857186256426589 | 0.999997914989212 | 0.999997914989212 | TNNI3/NOS1 | 2 | FALSE | FALSE |
| robust_up | BP | GO:0021545 | cranial nerve development | 2/1235 | 29/10880 | 0.857186256426589 | 0.999997914989212 | 0.999997914989212 | EXT1/SLITRK6 | 2 | FALSE | FALSE |
| robust_up | BP | GO:0030511 | positive regulation of transforming growth factor beta r | 2/1235 | 29/10880 | 0.857186256426589 | 0.999997914989212 | 0.999997914989212 | MYOCD/MEN1 | 2 | FALSE | FALSE |
| robust_up | BP | GO:0031116 | positive regulation of microtubule polymerization | 2/1235 | 29/10880 | 0.857186256426589 | 0.999997914989212 | 0.999997914989212 | SLAIN1/PAK1 | 2 | FALSE | FALSE |
| robust_up | BP | GO:0033046 | negative regulation of sister chromatid segregation | 2/1235 | 29/10880 | 0.857186256426589 | 0.999997914989212 | 0.999997914989212 | MAD2L1/CCNB1 | 2 | FALSE | FALSE |
| robust_up | BP | GO:0033048 | negative regulation of mitotic sister chromatid segregati | 2/1235 | 29/10880 | 0.857186256426589 | 0.999997914989212 | 0.999997914989212 | MAD2L1/CCNB1 | 2 | FALSE | FALSE |
| robust_up | BP | GO:0033260 | nuclear DNA replication | 2/1235 | 29/10880 | 0.857186256426589 | 0.999997914989212 | 0.999997914989212 | RECQL5/MCM6 | 2 | FALSE | FALSE |
| robust_up | BP | GO:0035459 | vesicle cargo loading | 2/1235 | 29/10880 | 0.857186256426589 | 0.999997914989212 | 0.999997914989212 | KIF13A/AP3M2 | 2 | FALSE | FALSE |
| robust_up | BP | GO:0045104 | intermediate filament cytoskeleton organization | 2/1235 | 29/10880 | 0.857186256426589 | 0.999997914989212 | 0.999997914989212 | GFAP/SOD1 | 2 | FALSE | FALSE |
| robust_up | BP | GO:0045841 | negative regulation of mitotic metaphase/anaphase tran | 2/1235 | 29/10880 | 0.857186256426589 | 0.999997914989212 | 0.999997914989212 | MAD2L1/CCNB1 | 2 | FALSE | FALSE |
| robust_up | BP | GO:0046839 | phospholipid dephosphorylation | 2/1235 | 29/10880 | 0.857186256426589 | 0.999997914989212 | 0.999997914989212 | INPP5D/EPHX2 | 2 | FALSE | FALSE |
| robust_up | BP | GO:0048246 | macrophage chemotaxis | 2/1235 | 29/10880 | 0.857186256426589 | 0.999997914989212 | 0.999997914989212 | IL34/MDK | 2 | FALSE | FALSE |
| robust_up | BP | GO:0051703 | biological process involved in intraspecies interaction | 2/1235 | 29/10880 | 0.857186256426589 | 0.999997914989212 | 0.999997914989212 | EXT1/ATXN1 | 2 | FALSE | FALSE |
| robust_up | BP | GO:0060074 | synapse maturation | 2/1235 | 29/10880 | 0.857186256426589 | 0.999997914989212 | 0.999997914989212 | CAMK2B/SEZ6L | 2 | FALSE | FALSE |
| robust_up | BP | GO:0098815 | modulation of excitatory postsynaptic potential | 2/1235 | 29/10880 | 0.857186256426589 | 0.999997914989212 | 0.999997914989212 | RGS4/TMEM25 | 2 | FALSE | FALSE |
| robust_up | BP | GO:1903580 | positive regulation of ATP metabolic process | 2/1235 | 29/10880 | 0.857186256426589 | 0.999997914989212 | 0.999997914989212 | UCHL1/NDUFC2 | 2 | FALSE | FALSE |
| robust_up | BP | GO:1903846 | positive regulation of cellular response to transforming | 2/1235 | 29/10880 | 0.857186256426589 | 0.999997914989212 | 0.999997914989212 | MYOCD/MEN1 | 2 | FALSE | FALSE |
| robust_up | BP | GO:2000816 | negative regulation of mitotic sister chromatid separatio | 2/1235 | 29/10880 | 0.857186256426589 | 0.999997914989212 | 0.999997914989212 | MAD2L1/CCNB1 | 2 | FALSE | FALSE |
| robust_up | BP | GO:1901990 | regulation of mitotic cell cycle phase transition | 24/1235 | 254/10880 | 0.85810594889646 | 0.999997914989212 | 0.999997914989212 | CCND1/BRSK1/RPS27L/PRMT2/PKIA/DACT1/MAD2L1/C | 24 | FALSE | FALSE |
| robust_up | BP | GO:0009259 | ribonucleotide metabolic process | 27/1235 | 283/10880 | 0.858181943169359 | 0.999997914989212 | 0.999997914989212 | NPPA/HPRT1/BPNT1/NDUFB8/NDUFV3/NMNAT1/XPO4/ | 27 | TRUE | FALSE |
| robust_up | BP | GO:0010594 | regulation of endothelial cell migration | 13/1235 | 146/10880 | 0.859215284572065 | 0.999997914989212 | 0.999997914989212 | HDAC9/SEMA5A/HSPB1/SMOC2/PDCD6/GADD45A/FGF1 | 13 | FALSE | FALSE |
| robust_up | BP | GO:0048589 | developmental growth | 48/1235 | 483/10880 | 0.859544583988186 | 0.999997914989212 | 0.999997914989212 | PTGFRN/SEMA5A/EXT1/RGS2/NPPA/IMPACT/COLQ/BBS | 48 | TRUE | FALSE |
| robust_up | BP | GO:0032365 | intracellular lipid transport | 3/1235 | 41/10880 | 0.859582609591534 | 0.999997914989212 | 0.999997914989212 | VPS52/ARV1/SCP2 | 3 | FALSE | FALSE |
| robust_up | BP | GO:0045665 | negative regulation of neuron differentiation | 3/1235 | 41/10880 | 0.859582609591534 | 0.999997914989212 | 0.999997914989212 | HMG20A/B2M/IRX3 | 3 | FALSE | FALSE |
| robust_up | BP | GO:0045668 | negative regulation of osteoblast differentiation | 3/1235 | 41/10880 | 0.859582609591534 | 0.999997914989212 | 0.999997914989212 | VEGFC/HAND2/MEN1 | 3 | FALSE | FALSE |
| robust_up | BP | GO:0071300 | cellular response to retinoic acid | 3/1235 | 41/10880 | 0.859582609591534 | 0.999997914989212 | 0.999997914989212 | HAND2/FZD7/CYP26B1 | 3 | FALSE | FALSE |
| robust_up | BP | GO:1901224 | positive regulation of non-canonical NF-kappaB signal tr | 3/1235 | 41/10880 | 0.859582609591534 | 0.999997914989212 | 0.999997914989212 | ZNF268/AGO1/NOD1 | 3 | FALSE | FALSE |
| robust_up | BP | GO:0071383 | cellular response to steroid hormone stimulus | 16/1235 | 176/10880 | 0.859753203545429 | 0.999997914989212 | 0.999997914989212 | FECH/TRIM68/PRMT2/PMEPA1/TRIP4/ESR1/PAK1/PAQR | 16 | FALSE | FALSE |
| robust_up | BP | GO:0007186 | G protein-coupled receptor signaling pathway | 41/1235 | 417/10880 | 0.859827999235347 | 0.999997914989212 | 0.999997914989212 | PRKACB/SORL1/APOA1/RGS2/NPPA/GRM1/ARRDC3/BIC | 41 | TRUE | FALSE |
| robust_up | BP | GO:2000045 | regulation of G1/S transition of mitotic cell cycle | 11/1235 | 126/10880 | 0.860446177531564 | 0.999997914989212 | 0.999997914989212 | CCND1/RPS27L/PRMT2/DACT1/MNAT1/ECD/CCND2/INH | 11 | FALSE | FALSE |
| robust_up | BP | GO:0008380 | RNA splicing | 40/1235 | 408/10880 | 0.861669990535607 | 0.999997914989212 | 0.999997914989212 | TTF2/SCAF11/PPIE/SNRPB2/LSM7/SF3B6/PPWD1/DDX3 | 40 | FALSE | FALSE |
| robust_up | BP | GO:0006195 | purine nucleotide catabolic process | 10/1235 | 116/10880 | 0.861780997700857 | 0.999997914989212 | 0.999997914989212 | HPRT1/DNPH1/XPO4/PFKL/GAPDH/UCHL1/IER3/MFSD8 | 10 | FALSE | FALSE |
| robust_up | BP | GO:0002761 | regulation of myeloid leukocyte differentiation | 7/1235 | 85/10880 | 0.862664853319874 | 0.999997914989212 | 0.999997914989212 | IL34/INPP5D/LRRC17/IRF7/INHBA/CASP8/CD74 | 7 | FALSE | FALSE |
| robust_up | BP | GO:0019364 | pyridine nucleotide catabolic process | 7/1235 | 85/10880 | 0.862664853319874 | 0.999997914989212 | 0.999997914989212 | XPO4/PFKL/GAPDH/UCHL1/IER3/MFSD8/SARM1 | 7 | FALSE | FALSE |
| robust_up | BP | GO:0042752 | regulation of circadian rhythm | 7/1235 | 85/10880 | 0.862664853319874 | 0.999997914989212 | 0.999997914989212 | MAGED1/MAPK10/HNRNPD/HDAC3/PTGDS/CRY2/MTA1 | 7 | FALSE | FALSE |
| robust_up | BP | GO:0046032 | ADP catabolic process | 7/1235 | 85/10880 | 0.862664853319874 | 0.999997914989212 | 0.999997914989212 | XPO4/PFKL/GAPDH/UCHL1/IER3/MFSD8/NT5E | 7 | FALSE | FALSE |
| robust_up | BP | GO:0046777 | protein autophosphorylation | 9/1235 | 106/10880 | 0.863763684968013 | 0.999997914989212 | 0.999997914989212 | VRK1/CAMK2B/TNNI3K/CAMKK2/CAMK2A/EPHA7/STK3 | 9 | FALSE | FALSE |
| robust_up | BP | GO:1903828 | negative regulation of protein localization | 15/1235 | 167/10880 | 0.865193287794144 | 0.999997914989212 | 0.999997914989212 | MDFIC/VSNL1/MAGED1/FBXO4/GBP1/LYPLAL1/PKIA/SU | 15 | FALSE | FALSE |
| robust_up | BP | GO:0031032 | actomyosin structure organization | 16/1235 | 177/10880 | 0.865444878998547 | 0.999997914989212 | 0.999997914989212 | APOA1/FHOD3/MYL2/TTC8/EPB41/EVL/PGM5/FRMD5/ | 16 | FALSE | FALSE |
| robust_up | BP | GO:0016032 | viral process | 29/1235 | 304/10880 | 0.865992790607203 | 0.999997914989212 | 0.999997914989212 | MDFIC/PCBP2/BICD1/TNFRSF4/PPIE/ISG15/OAS3/EIF2D | 29 | FALSE | FALSE |
| robust_up | BP | GO:0031345 | negative regulation of cell projection organization | 12/1235 | 137/10880 | 0.866032982762337 | 0.999997914989212 | 0.999997914989212 | SEMA5A/THY1/GFAP/LIMK2/EVL/KIF24/B2M/ODF2L/IT | 12 | FALSE | FALSE |
| robust_up | BP | GO:0030071 | regulation of mitotic metaphase/anaphase transition | 5/1235 | 64/10880 | 0.86617589781518 | 0.999997914989212 | 0.999997914989212 | MAD2L1/CDC23/SMARCE1/CCNB1/BRD7 | 5 | FALSE | FALSE |
| robust_up | BP | GO:0030239 | myofibril assembly | 5/1235 | 64/10880 | 0.86617589781518 | 0.999997914989212 | 0.999997914989212 | FHOD3/MYL2/PGM5/MYOM2/TNNT3 | 5 | FALSE | FALSE |
| robust_up | BP | GO:0043489 | RNA stabilization | 5/1235 | 64/10880 | 0.86617589781518 | 0.999997914989212 | 0.999997914989212 | ZCCHC17/HNRNPD/RBM10/TRAF2/ANGEL2 | 5 | FALSE | FALSE |
| robust_up | BP | GO:0051865 | protein autoubiquitination | 5/1235 | 64/10880 | 0.86617589781518 | 0.999997914989212 | 0.999997914989212 | TRIM68/RCHY1/RBX1/TRAF2/MTA1 | 5 | FALSE | FALSE |
| robust_up | BP | GO:0051248 | negative regulation of protein metabolic process | 46/1235 | 466/10880 | 0.866198538752935 | 0.999997914989212 | 0.999997914989212 | HMG20A/BEX4/SORL1/RGS2/NPPA/THY1/BEX1/ISG15/G | 46 | TRUE | FALSE |
| robust_up | BP | GO:0140014 | mitotic nuclear division | 18/1235 | 197/10880 | 0.866491521187936 | 0.999997914989212 | 0.999997914989212 | MZT1/SKA2/TOM1L2/EML4/MAD2L1/CCDC8/REEP4/KIF | 18 | FALSE | FALSE |
| robust_up | BP | GO:0006695 | cholesterol biosynthetic process | 4/1235 | 53/10880 | 0.866538876215823 | 0.999997914989212 | 0.999997914989212 | APOA1/FGF1/MSMO1/ARV1 | 4 | FALSE | FALSE |
| robust_up | BP | GO:0007585 | respiratory gaseous exchange by respiratory system | 4/1235 | 53/10880 | 0.866538876215823 | 0.999997914989212 | 0.999997914989212 | TTLL1/ADH5/CSF2RB/COX5B | 4 | FALSE | FALSE |
| robust_up | BP | GO:0051145 | smooth muscle cell differentiation | 4/1235 | 53/10880 | 0.866538876215823 | 0.999997914989212 | 0.999997914989212 | MYOCD/EFEMP2/MEF2C/KIT | 4 | FALSE | FALSE |
| robust_up | BP | GO:0051304 | chromosome separation | 4/1235 | 53/10880 | 0.866538876215823 | 0.999997914989212 | 0.999997914989212 | MAD2L1/RECQL5/CDC23/CCNB1 | 4 | FALSE | FALSE |
| robust_up | BP | GO:0061180 | mammary gland epithelium development | 4/1235 | 53/10880 | 0.866538876215823 | 0.999997914989212 | 0.999997914989212 | BAX/CCND1/ESR1/NR3C1 | 4 | FALSE | FALSE |
| robust_up | BP | GO:1902653 | secondary alcohol biosynthetic process | 4/1235 | 53/10880 | 0.866538876215823 | 0.999997914989212 | 0.999997914989212 | APOA1/FGF1/MSMO1/ARV1 | 4 | FALSE | FALSE |
| robust_up | BP | GO:0030879 | mammary gland development | 8/1235 | 96/10880 | 0.866575088112357 | 0.999997914989212 | 0.999997914989212 | BAX/CCND1/APLN/OAS2/ESR1/SLC22A4/NR3C1/ITGA2 | 8 | FALSE | FALSE |
| robust_up | BP | GO:0043200 | response to amino acid | 8/1235 | 96/10880 | 0.866575088112357 | 0.999997914989212 | 0.999997914989212 | COL16A1/HNRNPD/SESN2/COL4A6/PRMT1/RBX1/CPEB | 8 | FALSE | FALSE |
| robust_up | BP | GO:0002791 | regulation of peptide secretion | 11/1235 | 127/10880 | 0.867052988816287 | 0.999997914989212 | 0.999997914989212 | VSNL1/DYNLL1/NR0B2/PFKL/APLN/UQCC2/SIRT4/GPR2 | 11 | FALSE | FALSE |
| robust_up | BP | GO:0051494 | negative regulation of cytoskeleton organization | 11/1235 | 127/10880 | 0.867052988816287 | 0.999997914989212 | 0.999997914989212 | STMN1/MID1/EML2/PHLDB2/CIB1/SSH3/ARHGEF2/BBO | 11 | FALSE | FALSE |
| robust_up | BP | GO:0050773 | regulation of dendrite development | 6/1235 | 75/10880 | 0.867764900591557 | 0.999997914989212 | 0.999997914989212 | CAMK2B/MAPRE3/SLC30A1/RTN4IP1/PTN/SARM1 | 6 | FALSE | FALSE |
| robust_up | BP | GO:1901989 | positive regulation of cell cycle phase transition | 6/1235 | 75/10880 | 0.867764900591557 | 0.999997914989212 | 0.999997914989212 | CCND1/CDC25A/CCND2/CDC23/MTA3/CCNB1 | 6 | FALSE | FALSE |
| robust_up | BP | GO:0071772 | response to BMP | 10/1235 | 117/10880 | 0.868592942934272 | 0.999997914989212 | 0.999997914989212 | SORL1/EXT1/SFRP4/FZD1/ACVR2A/HTRA1/DAND5/PRM | 10 | FALSE | FALSE |
| robust_up | BP | GO:0071773 | cellular response to BMP stimulus | 10/1235 | 117/10880 | 0.868592942934272 | 0.999997914989212 | 0.999997914989212 | SORL1/EXT1/SFRP4/FZD1/ACVR2A/HTRA1/DAND5/PRM | 10 | FALSE | FALSE |

| set | ONTOLOGY | ID | Description | GeneRatio | BgRatio | pvalue | p.adjust | qvalue | geneID | Count | contains_NPPA | contains_NPPB |
|---|---|---|---|---|---|---|---|---|---|---|---|---|
| robust_up | BP | GO:0006605 | protein targeting | 25/1235 | 266/10880 | 0.868977130513018 | 0.999997914989212 | 0.999997914989212 | SORL1/PEX19/RASSF9/SEC61A2/VPS52/NAGPA/PEX1/SP | 25 | FALSE | FALSE |
| robust_up | BP | GO:0009156 | ribonucleoside monophosphate biosynthetic process | 2/1235 | 30/10880 | 0.869989455536015 | 0.999997914989212 | 0.999997914989212 | HPRT1/DHODH | 2 | FALSE | FALSE |
| robust_up | BP | GO:0021575 | hindbrain morphogenesis | 2/1235 | 30/10880 | 0.869989455536015 | 0.999997914989212 | 0.999997914989212 | TTLL1/COQ8B | 2 | FALSE | FALSE |
| robust_up | BP | GO:0035825 | homologous recombination | 2/1235 | 30/10880 | 0.869989455536015 | 0.999997914989212 | 0.999997914989212 | MCMDC2/SLX4 | 2 | FALSE | FALSE |
| robust_up | BP | GO:0045981 | positive regulation of nucleotide metabolic process | 2/1235 | 30/10880 | 0.869989455536015 | 0.999997914989212 | 0.999997914989212 | UCHL1/NDUFC2 | 2 | FALSE | FALSE |
| robust_up | BP | GO:0048536 | spleen development | 2/1235 | 30/10880 | 0.869989455536015 | 0.999997914989212 | 0.999997914989212 | COA5/FLVCR1 | 2 | FALSE | FALSE |
| robust_up | BP | GO:0060416 | response to growth hormone | 2/1235 | 30/10880 | 0.869989455536015 | 0.999997914989212 | 0.999997914989212 | LEPROTL1/SRD5A1 | 2 | FALSE | FALSE |
| robust_up | BP | GO:0060563 | neuroepithelial cell differentiation | 2/1235 | 30/10880 | 0.869989455536015 | 0.999997914989212 | 0.999997914989212 | TMEM231/IFT80 | 2 | FALSE | FALSE |
| robust_up | BP | GO:0060765 | regulation of androgen receptor signaling pathway | 2/1235 | 30/10880 | 0.869989455536015 | 0.999997914989212 | 0.999997914989212 | TRIM68/PRMT2 | 2 | FALSE | FALSE |
| robust_up | BP | GO:0070302 | regulation of stress-activated protein kinase signaling c | 2/1235 | 30/10880 | 0.869989455536015 | 0.999997914989212 | 0.999997914989212 | MID1/NOD1 | 2 | FALSE | FALSE |
| robust_up | BP | GO:0070873 | regulation of glycogen metabolic process | 2/1235 | 30/10880 | 0.869989455536015 | 0.999997914989212 | 0.999997914989212 | PPP1R3C/POMC | 2 | FALSE | FALSE |
| robust_up | BP | GO:0120009 | intermembrane lipid transfer | 2/1235 | 30/10880 | 0.869989455536015 | 0.999997914989212 | 0.999997914989212 | PLEKHA8P1/SCP2 | 2 | FALSE | FALSE |
| robust_up | BP | GO:1900544 | positive regulation of purine nucleotide metabolic proce | 2/1235 | 30/10880 | 0.869989455536015 | 0.999997914989212 | 0.999997914989212 | UCHL1/NDUFC2 | 2 | FALSE | FALSE |
| robust_up | BP | GO:1901798 | positive regulation of signal transduction by p53 class m | 2/1235 | 30/10880 | 0.869989455536015 | 0.999997914989212 | 0.999997914989212 | CDK5RAP3/ZNHIT1 | 2 | FALSE | FALSE |
| robust_up | BP | GO:1902100 | negative regulation of metaphase/anaphase transition o | 2/1235 | 30/10880 | 0.869989455536015 | 0.999997914989212 | 0.999997914989212 | MAD2L1/CCNB1 | 2 | FALSE | FALSE |
| robust_up | BP | GO:1902692 | regulation of neuroblast proliferation | 2/1235 | 30/10880 | 0.869989455536015 | 0.999997914989212 | 0.999997914989212 | VEGFC/PTN | 2 | FALSE | FALSE |
| robust_up | BP | GO:1902882 | regulation of response to oxidative stress | 2/1235 | 30/10880 | 0.869989455536015 | 0.999997914989212 | 0.999997914989212 | SESN2/RBX1 | 2 | FALSE | FALSE |
| robust_up | BP | GO:1903351 | cellular response to dopamine | 2/1235 | 30/10880 | 0.869989455536015 | 0.999997914989212 | 0.999997914989212 | GNA14/RGS4 | 2 | FALSE | FALSE |
| robust_up | BP | GO:1905819 | negative regulation of chromosome separation | 2/1235 | 30/10880 | 0.869989455536015 | 0.999997914989212 | 0.999997914989212 | MAD2L1/CCNB1 | 2 | FALSE | FALSE |
| robust_up | BP | GO:0006639 | acylglycerol metabolic process | 7/1235 | 86/10880 | 0.870464329330554 | 0.999997914989212 | 0.999997914989212 | SORL1/DGKE/PNPLA4/SLC22A4/LMF1/GPAM/MBOAT7 | 7 | FALSE | FALSE |
| robust_up | BP | GO:0031670 | cellular response to nutrient | 3/1235 | 42/10880 | 0.870500391695151 | 0.999997914989212 | 0.999997914989212 | GDAP1/PENK/PRMT1 | 3 | FALSE | FALSE |
| robust_up | BP | GO:0032371 | regulation of sterol transport | 3/1235 | 42/10880 | 0.870500391695151 | 0.999997914989212 | 0.999997914989212 | APOA1/ARV1/SCP2 | 3 | FALSE | FALSE |
| robust_up | BP | GO:0032374 | regulation of cholesterol transport | 3/1235 | 42/10880 | 0.870500391695151 | 0.999997914989212 | 0.999997914989212 | APOA1/ARV1/SCP2 | 3 | FALSE | FALSE |
| robust_up | BP | GO:0042267 | natural killer cell mediated cytotoxicity | 3/1235 | 42/10880 | 0.870500391695151 | 0.999997914989212 | 0.999997914989212 | INPP5D/HLA-B/KLRD1 | 3 | FALSE | FALSE |
| robust_up | BP | GO:0045948 | positive regulation of translational initiation | 3/1235 | 42/10880 | 0.870500391695151 | 0.999997914989212 | 0.999997914989212 | KHDRBS1/USP4/POLR2G | 3 | FALSE | FALSE |
| robust_up | BP | GO:0046635 | positive regulation of alpha-beta T cell activation | 3/1235 | 42/10880 | 0.870500391695151 | 0.999997914989212 | 0.999997914989212 | PTPRC/SHB/NKAP | 3 | FALSE | FALSE |
| robust_up | BP | GO:0048146 | positive regulation of fibroblast proliferation | 3/1235 | 42/10880 | 0.870500391695151 | 0.999997914989212 | 0.999997914989212 | ESR1/CCNB1/CD74 | 3 | FALSE | FALSE |
| robust_up | BP | GO:0070509 | calcium ion import | 3/1235 | 42/10880 | 0.870500391695151 | 0.999997914989212 | 0.999997914989212 | TRPV3/SLC30A1/MCUR1 | 3 | FALSE | FALSE |
| robust_up | BP | GO:0180064 | protein O-linked glycosylation via xylose | 3/1235 | 42/10880 | 0.870500391695151 | 0.999997914989212 | 0.999997914989212 | EXT1/EXTL1/XYLT2 | 3 | FALSE | FALSE |
| robust_up | BP | GO:0090287 | regulation of cellular response to growth factor stimulus | 23/1235 | 247/10880 | 0.871129340777955 | 0.999997914989212 | 0.999997914989212 | MYOCD/SORL1/PMEPA1/SMOC2/APLN/SFRP4/TSPAN32 | 23 | FALSE | FALSE |
| robust_up | BP | GO:0043408 | regulation of MAPK cascade | 43/1235 | 439/10880 | 0.871136817619743 | 0.999997914989212 | 0.999997914989212 | MDFIC/RGS2/NPPA/GRM1/MTURN/NRK/IL34/EDA2R/G[illegible] | 43 | TRUE | FALSE |
| robust_up | BP | GO:0000027 | ribosomal large subunit assembly | 1/1235 | 17/10880 | 0.871248927625331 | 0.999997914989212 | 0.999997914989212 | MRM2 | 1 | FALSE | FALSE |
| robust_up | BP | GO:0003215 | cardiac right ventricle morphogenesis | 1/1235 | 17/10880 | 0.871248927625331 | 0.999997914989212 | 0.999997914989212 | HAND2 | 1 | FALSE | FALSE |
| robust_up | BP | GO:0006337 | nucleosome disassembly | 1/1235 | 17/10880 | 0.871248927625331 | 0.999997914989212 | 0.999997914989212 | SMARCE1 | 1 | FALSE | FALSE |
| robust_up | BP | GO:0008334 | histone mRNA metabolic process | 1/1235 | 17/10880 | 0.871248927625331 | 0.999997914989212 | 0.999997914989212 | DCP2 | 1 | FALSE | FALSE |
| robust_up | BP | GO:0010715 | regulation of extracellular matrix disassembly | 1/1235 | 17/10880 | 0.871248927625331 | 0.999997914989212 | 0.999997914989212 | FSCN1 | 1 | FALSE | FALSE |
| robust_up | BP | GO:0015936 | coenzyme A metabolic process | 1/1235 | 17/10880 | 0.871248927625331 | 0.999997914989212 | 0.999997914989212 | PPCS | 1 | FALSE | FALSE |
| robust_up | BP | GO:0031128 | developmental induction | 1/1235 | 17/10880 | 0.871248927625331 | 0.999997914989212 | 0.999997914989212 | FGF1 | 1 | FALSE | FALSE |
| robust_up | BP | GO:0032288 | myelin assembly | 1/1235 | 17/10880 | 0.871248927625331 | 0.999997914989212 | 0.999997914989212 | TENM4 | 1 | FALSE | FALSE |
| robust_up | BP | GO:0032633 | interleukin-4 production | 1/1235 | 17/10880 | 0.871248927625331 | 0.999997914989212 | 0.999997914989212 | IL1RAP | 1 | FALSE | FALSE |
| robust_up | BP | GO:0032673 | regulation of interleukin-4 production | 1/1235 | 17/10880 | 0.871248927625331 | 0.999997914989212 | 0.999997914989212 | IL1RAP | 1 | FALSE | FALSE |
| robust_up | BP | GO:0032928 | regulation of superoxide anion generation | 1/1235 | 17/10880 | 0.871248927625331 | 0.999997914989212 | 0.999997914989212 | SOD1 | 1 | FALSE | FALSE |
| robust_up | BP | GO:0032930 | positive regulation of superoxide anion generation | 1/1235 | 17/10880 | 0.871248927625331 | 0.999997914989212 | 0.999997914989212 | SOD1 | 1 | FALSE | FALSE |
| robust_up | BP | GO:0035136 | forelimb morphogenesis | 1/1235 | 17/10880 | 0.871248927625331 | 0.999997914989212 | 0.999997914989212 | TBX5 | 1 | FALSE | FALSE |
| robust_up | BP | GO:0035137 | hindlimb morphogenesis | 1/1235 | 17/10880 | 0.871248927625331 | 0.999997914989212 | 0.999997914989212 | AFF3 | 1 | FALSE | FALSE |
| robust_up | BP | GO:0035235 | ionotropic glutamate receptor signaling pathway | 1/1235 | 17/10880 | 0.871248927625331 | 0.999997914989212 | 0.999997914989212 | MEF2C | 1 | FALSE | FALSE |
| robust_up | BP | GO:0036444 | calcium import into the mitochondrion | 1/1235 | 17/10880 | 0.871248927625331 | 0.999997914989212 | 0.999997914989212 | MCUR1 | 1 | FALSE | FALSE |
| robust_up | BP | GO:0039694 | viral RNA genome replication | 1/1235 | 17/10880 | 0.871248927625331 | 0.999997914989212 | 0.999997914989212 | PCBP2 | 1 | FALSE | FALSE |
| robust_up | BP | GO:0043923 | host-mediated activation of viral transcription | 1/1235 | 17/10880 | 0.871248927625331 | 0.999997914989212 | 0.999997914989212 | HPN | 1 | FALSE | FALSE |
| robust_up | BP | GO:0045472 | response to ether | 1/1235 | 17/10880 | 0.871248927625331 | 0.999997914989212 | 0.999997914989212 | HNRNPD | 1 | FALSE | FALSE |
| robust_up | BP | GO:0046697 | decidualization | 1/1235 | 17/10880 | 0.871248927625331 | 0.999997914989212 | 0.999997914989212 | PTN | 1 | FALSE | FALSE |
| robust_up | BP | GO:0046827 | positive regulation of protein export from nucleus | 1/1235 | 17/10880 | 0.871248927625331 | 0.999997914989212 | 0.999997914989212 | XPO4 | 1 | FALSE | FALSE |
| robust_up | BP | GO:0048566 | embryonic digestive tract development | 1/1235 | 17/10880 | 0.871248927625331 | 0.999997914989212 | 0.999997914989212 | VPS52 | 1 | FALSE | FALSE |
| robust_up | BP | GO:0048846 | axon extension involved in axon guidance | 1/1235 | 17/10880 | 0.871248927625331 | 0.999997914989212 | 0.999997914989212 | SEMA5A | 1 | FALSE | FALSE |
| robust_up | BP | GO:0051988 | regulation of attachment of spindle microtubules to kin | 1/1235 | 17/10880 | 0.871248927625331 | 0.999997914989212 | 0.999997914989212 | CCNB1 | 1 | FALSE | FALSE |
| robust_up | BP | GO:0060216 | definitive hemopoiesis | 1/1235 | 17/10880 | 0.871248927625331 | 0.999997914989212 | 0.999997914989212 | CDK5RAP3 | 1 | FALSE | FALSE |
| robust_up | BP | GO:0061318 | renal filtration cell differentiation | 1/1235 | 17/10880 | 0.871248927625331 | 0.999997914989212 | 0.999997914989212 | EXT1 | 1 | FALSE | FALSE |
| robust_up | BP | GO:0070525 | tRNA threonylcarbamoyladenosine metabolic process | 1/1235 | 17/10880 | 0.871248927625331 | 0.999997914989212 | 0.999997914989212 | GTPBP3 | 1 | FALSE | FALSE |
| robust_up | BP | GO:0071499 | cellular response to laminar fluid shear stress | 1/1235 | 17/10880 | 0.871248927625331 | 0.999997914989212 | 0.999997914989212 | PRKACB | 1 | FALSE | FALSE |
| robust_up | BP | GO:0072112 | podocyte differentiation | 1/1235 | 17/10880 | 0.871248927625331 | 0.999997914989212 | 0.999997914989212 | EXT1 | 1 | FALSE | FALSE |
| robust_up | BP | GO:0072311 | glomerular epithelial cell differentiation | 1/1235 | 17/10880 | 0.871248927625331 | 0.999997914989212 | 0.999997914989212 | EXT1 | 1 | FALSE | FALSE |
| robust_up | BP | GO:0072673 | lamellipodium morphogenesis | 1/1235 | 17/10880 | 0.871248927625331 | 0.999997914989212 | 0.999997914989212 | ENPP2 | 1 | FALSE | FALSE |

| set | ONTOLOGY | ID | Description | GeneRatio | BgRatio | pvalue | p.adjust | qvalue | geneID | Count | contains_NPPA | contains_NPPB |
|---|---|---|---|---|---|---|---|---|---|---|---|---|
| robust_up | BP | GO:0086014 | atrial cardiac muscle cell action potential | 1/1235 | 17/10880 | 0.871248927625331 | 0.999997914989212 | 0.999997914989212 | KCNJ3 | 1 | FALSE | FALSE |
| robust_up | BP | GO:0086026 | atrial cardiac muscle cell to AV node cell signaling | 1/1235 | 17/10880 | 0.871248927625331 | 0.999997914989212 | 0.999997914989212 | KCNJ3 | 1 | FALSE | FALSE |
| robust_up | BP | GO:0086066 | atrial cardiac muscle cell to AV node cell communication | 1/1235 | 17/10880 | 0.871248927625331 | 0.999997914989212 | 0.999997914989212 | KCNJ3 | 1 | FALSE | FALSE |
| robust_up | BP | GO:0090025 | regulation of monocyte chemotaxis | 1/1235 | 17/10880 | 0.871248927625331 | 0.999997914989212 | 0.999997914989212 | LGMN | 1 | FALSE | FALSE |
| robust_up | BP | GO:0097707 | ferroptosis | 1/1235 | 17/10880 | 0.871248927625331 | 0.999997914989212 | 0.999997914989212 | HDAC3 | 1 | FALSE | FALSE |
| robust_up | BP | GO:1902284 | neuron projection extension involved in neuron projecti | 1/1235 | 17/10880 | 0.871248927625331 | 0.999997914989212 | 0.999997914989212 | SEMA5A | 1 | FALSE | FALSE |
| robust_up | BP | GO:1904294 | positive regulation of ERAD pathway | 1/1235 | 17/10880 | 0.871248927625331 | 0.999997914989212 | 0.999997914989212 | UBQLN2 | 1 | FALSE | FALSE |
| robust_up | BP | GO:0120035 | regulation of plasma membrane bounded cell projection | 47/1235 | 477/10880 | 0.871609492016179 | 0.999997914989212 | 0.999997914989212 | SEMA5A/RGS2/CAMK2B/SERPINI1/THY1/BRSK1/MAP6/[illegible] | 47 | FALSE | FALSE |
| robust_up | BP | GO:0006486 | protein glycosylation | 12/1235 | 138/10880 | 0.872207333569334 | 0.999997914989212 | 0.999997914989212 | EXT1/DPM1/OST4/NAGPA/TUSC3/EXTL1/B3GALNT1/L | 12 | FALSE | FALSE |
| robust_up | BP | GO:0043413 | macromolecule glycosylation | 12/1235 | 138/10880 | 0.872207333569334 | 0.999997914989212 | 0.999997914989212 | EXT1/DPM1/OST4/NAGPA/TUSC3/EXTL1/B3GALNT1/L | 12 | FALSE | FALSE |
| robust_up | BP | GO:0043410 | positive regulation of MAPK cascade | 28/1235 | 296/10880 | 0.873058579075905 | 0.999997914989212 | 0.999997914989212 | GRM1/MTURN/NRK/IL34/EDA2R/NMNAT1/ADAM8/PTP | 28 | FALSE | FALSE |
| robust_up | BP | GO:0070252 | actin-mediated cell contraction | 8/1235 | 97/10880 | 0.873805202019809 | 0.999997914989212 | 0.999997914989212 | SCN2B/TNNI3/SUMO1/NOS1/KCNJ3/EPDR1/BIN1/LIMCH | 8 | FALSE | FALSE |
| robust_up | BP | GO:0072665 | protein localization to vacuole | 8/1235 | 97/10880 | 0.873805202019809 | 0.999997914989212 | 0.999997914989212 | SORL1/GBP1/NAGPA/VPS8/CLU/GGA3/PRMT1/LAMTOR | 8 | FALSE | FALSE |
| robust_up | BP | GO:1902099 | regulation of metaphase/anaphase transition of cell cycl | 5/1235 | 65/10880 | 0.874854066251706 | 0.999997914989212 | 0.999997914989212 | MAD2L1/CDC23/SMARCE1/CCNB1/BRD7 | 5 | FALSE | FALSE |
| robust_up | BP | GO:0070374 | positive regulation of ERK1 and ERK2 cascade | 10/1235 | 118/10880 | 0.875132633984412 | 0.999997914989212 | 0.999997914989212 | MTURN/PTPRC/FGF1/INHBA/HAND2/FGFR3/CIB1/DUSP | 10 | FALSE | FALSE |
| robust_up | BP | GO:0003143 | embryonic heart tube morphogenesis | 4/1235 | 54/10880 | 0.875944036829217 | 0.999997914989212 | 0.999997914989212 | CCDC40/HAND2/MEF2C/NPHP3 | 4 | FALSE | FALSE |
| robust_up | BP | GO:0014855 | striated muscle cell proliferation | 4/1235 | 54/10880 | 0.875944036829217 | 0.999997914989212 | 0.999997914989212 | TENM4/MEF2C/TBX5/CCNB1 | 4 | FALSE | FALSE |
| robust_up | BP | GO:0016073 | snRNA metabolic process | 4/1235 | 54/10880 | 0.875944036829217 | 0.999997914989212 | 0.999997914989212 | SNAPC3/INTS3/RBM7/INTS9 | 4 | FALSE | FALSE |
| robust_up | BP | GO:0046626 | regulation of insulin receptor signaling pathway | 4/1235 | 54/10880 | 0.875944036829217 | 0.999997914989212 | 0.999997914989212 | SORL1/PAK1/RBX1/PIP4K2B | 4 | FALSE | FALSE |
| robust_up | BP | GO:0048008 | platelet-derived growth factor receptor signaling pathw | 4/1235 | 54/10880 | 0.875944036829217 | 0.999997914989212 | 0.999997914989212 | MYOCD/F3/IFT20/SNCA | 4 | FALSE | FALSE |
| robust_up | BP | GO:0050672 | negative regulation of lymphocyte proliferation | 4/1235 | 54/10880 | 0.875944036829217 | 0.999997914989212 | 0.999997914989212 | SPN/INPP5D/TSPAN32/GNRH1 | 4 | FALSE | FALSE |
| robust_up | BP | GO:0051058 | negative regulation of small GTPase mediated signal tra | 4/1235 | 54/10880 | 0.875944036829217 | 0.999997914989212 | 0.999997914989212 | CCDC125/STMN1/KCTD13/CGNL1 | 4 | FALSE | FALSE |
| robust_up | BP | GO:2000379 | positive regulation of reactive oxygen species metabolic | 4/1235 | 54/10880 | 0.875944036829217 | 0.999997914989212 | 0.999997914989212 | SOD1/GADD45A/ZNF205/SNCA | 4 | FALSE | FALSE |
| robust_up | BP | GO:0016358 | dendrite development | 16/1235 | 179/10880 | 0.876287386768058 | 0.999997914989212 | 0.999997914989212 | CAMK2B/HPRT1/MAP6/MAPRE3/SLC30A1/KIF1A/SRCIN | 16 | FALSE | FALSE |
| robust_up | BP | GO:0080135 | regulation of cellular response to stress | 44/1235 | 450/10880 | 0.876416012265921 | 0.999997914989212 | 0.999997914989212 | BAX/CBX8/THY1/HELB/MEAF6/PARP3/FBXO4/RAD52/M | 44 | FALSE | FALSE |
| robust_up | BP | GO:0006874 | intracellular calcium ion homeostasis | 17/1235 | 189/10880 | 0.87644076868294 | 0.999997914989212 | 0.999997914989212 | BAX/GRM1/SLC25A27/THY1/CXCL9/TNNI3/PTPRC/GHIT | 17 | FALSE | FALSE |
| robust_up | BP | GO:0048545 | response to steroid hormone | 24/1235 | 258/10880 | 0.876744965822819 | 0.999997914989212 | 0.999997914989212 | CCND1/FECH/TRIM68/PRMT2/PMEPA1/TRIP4/PTPRC/E | 24 | FALSE | FALSE |
| robust_up | BP | GO:0002685 | regulation of leukocyte migration | 13/1235 | 149/10880 | 0.877215935869162 | 0.999997914989212 | 0.999997914989212 | JAM3/THY1/IL34/SPN/ADAM8/ITGA4/C1QBP/MDK/VEG | 13 | FALSE | FALSE |
| robust_up | BP | GO:0030902 | hindbrain development | 9/1235 | 108/10880 | 0.877509822236992 | 0.999997914989212 | 0.999997914989212 | TTLL1/HNRNPD/PAK1/MDK/SEZ6L/WLS/COQ8B/KDM2B | 9 | FALSE | FALSE |
| robust_up | BP | GO:0016239 | positive regulation of macroautophagy | 7/1235 | 87/10880 | 0.877894894605895 | 0.999997914989212 | 0.999997914989212 | SESN2/CDK5RAP3/OMA1/TOMM7/PIP4K2B/MOAP1/NO | 7 | FALSE | FALSE |
| robust_up | BP | GO:2001252 | positive regulation of chromosome organization | 7/1235 | 87/10880 | 0.877894894605895 | 0.999997914989212 | 0.999997914989212 | FBXO4/PNKP/HNRNPD/RUVBL1/TFPT/INO80C/SLX4 | 7 | FALSE | FALSE |
| robust_up | BP | GO:0002253 | activation of immune response | 41/1235 | 422/10880 | 0.878188373521301 | 0.999997914989212 | 0.999997914989212 | NLRX1/BAX/PCBP2/THY1/KLHL6/GBP1/LYPLAL1/INPP5 | 41 | FALSE | FALSE |
| robust_up | BP | GO:0010720 | positive regulation of cell development | 29/1235 | 307/10880 | 0.87853682064158 | 0.999997914989212 | 0.999997914989212 | SEMA5A/CAMK2B/IL34/MAP6/GFAP/MME/ADAM8/INP | 29 | FALSE | FALSE |
| robust_up | BP | GO:0048705 | skeletal system morphogenesis | 11/1235 | 129/10880 | 0.879517131429014 | 0.999997914989212 | 0.999997914989212 | EXT1/IRX5/SFRP4/WDR48/NLE1/FGFR3/MEF2C/FLVCR1/ | 11 | FALSE | FALSE |
| robust_up | BP | GO:1902107 | positive regulation of leukocyte differentiation | 11/1235 | 129/10880 | 0.879517131429014 | 0.999997914989212 | 0.999997914989212 | IL34/ADAM8/INPP5D/PTPRC/MDK/SHB/CASP8/SMARCE | 11 | FALSE | FALSE |
| robust_up | BP | GO:1903708 | positive regulation of hemopoiesis | 11/1235 | 129/10880 | 0.879517131429014 | 0.999997914989212 | 0.999997914989212 | IL34/ADAM8/INPP5D/PTPRC/MDK/SHB/CASP8/SMARCE | 11 | FALSE | FALSE |
| robust_up | BP | GO:0002228 | natural killer cell mediated immunity | 3/1235 | 43/10880 | 0.880660940286378 | 0.999997914989212 | 0.999997914989212 | INPP5D/HLA-B/KLRD1 | 3 | FALSE | FALSE |
| robust_up | BP | GO:0003197 | endocardial cushion development | 3/1235 | 43/10880 | 0.880660940286378 | 0.999997914989212 | 0.999997914989212 | CRELD1/MDM4/TBX5 | 3 | FALSE | FALSE |
| robust_up | BP | GO:0032722 | positive regulation of chemokine production | 3/1235 | 43/10880 | 0.880660940286378 | 0.999997914989212 | 0.999997914989212 | OAS3/OAS1/CD74 | 3 | FALSE | FALSE |
| robust_up | BP | GO:0099024 | plasma membrane invagination | 3/1235 | 43/10880 | 0.880660940286378 | 0.999997914989212 | 0.999997914989212 | CLCN2/BIN2/ITGA2 | 3 | FALSE | FALSE |
| robust_up | BP | GO:1901800 | positive regulation of proteasomal protein catabolic pro | 8/1235 | 98/10880 | 0.880710952784348 | 0.999997914989212 | 0.999997914989212 | SUMO1/RCHY1/OSBPL7/CLU/PSMD10/RBX1/DNAJB2/U | 8 | FALSE | FALSE |
| robust_up | BP | GO:0023061 | signal release | 28/1235 | 298/10880 | 0.881298685346618 | 0.999997914989212 | 0.999997914989212 | CADPS/BRSK1/SNPH/VSNL1/DYNLL1/NR0B2/LIN7B/EFR | 28 | FALSE | FALSE |
| robust_up | BP | GO:0019068 | virion assembly | 2/1235 | 31/10880 | 0.881729010517933 | 0.999997914989212 | 0.999997914989212 | BICD1/SPCS1 | 2 | FALSE | FALSE |
| robust_up | BP | GO:0031112 | positive regulation of microtubule polymerization or de | 2/1235 | 31/10880 | 0.881729010517933 | 0.999997914989212 | 0.999997914989212 | SLAIN1/PAK1 | 2 | FALSE | FALSE |
| robust_up | BP | GO:0033146 | regulation of intracellular estrogen receptor signaling p | 2/1235 | 31/10880 | 0.881729010517933 | 0.999997914989212 | 0.999997914989212 | PAK1/SKP2 | 2 | FALSE | FALSE |
| robust_up | BP | GO:0045740 | positive regulation of DNA replication | 2/1235 | 31/10880 | 0.881729010517933 | 0.999997914989212 | 0.999997914989212 | CDC25A/KCTD13 | 2 | FALSE | FALSE |
| robust_up | BP | GO:0046473 | phosphatidic acid metabolic process | 2/1235 | 31/10880 | 0.881729010517933 | 0.999997914989212 | 0.999997914989212 | DGKE/GPAM | 2 | FALSE | FALSE |
| robust_up | BP | GO:0051985 | negative regulation of chromosome segregation | 2/1235 | 31/10880 | 0.881729010517933 | 0.999997914989212 | 0.999997914989212 | MAD2L1/CCNB1 | 2 | FALSE | FALSE |
| robust_up | BP | GO:0060711 | labyrinthine layer development | 2/1235 | 31/10880 | 0.881729010517933 | 0.999997914989212 | 0.999997914989212 | CASP8/PCDH12 | 2 | FALSE | FALSE |
| robust_up | BP | GO:1901185 | negative regulation of ERBB signaling pathway | 2/1235 | 31/10880 | 0.881729010517933 | 0.999997914989212 | 0.999997914989212 | NPPA/LGMN | 2 | TRUE | FALSE |
| robust_up | BP | GO:1901889 | negative regulation of cell junction assembly | 2/1235 | 31/10880 | 0.881729010517933 | 0.999997914989212 | 0.999997914989212 | EPHA7/PHLDB2 | 2 | FALSE | FALSE |
| robust_up | BP | GO:1903350 | response to dopamine | 2/1235 | 31/10880 | 0.881729010517933 | 0.999997914989212 | 0.999997914989212 | GNA14/RGS4 | 2 | FALSE | FALSE |
| robust_up | BP | GO:1905521 | regulation of macrophage migration | 2/1235 | 31/10880 | 0.881729010517933 | 0.999997914989212 | 0.999997914989212 | IL34/MDK | 2 | FALSE | FALSE |
| robust_up | BP | GO:0050865 | regulation of cell activation | 39/1235 | 404/10880 | 0.881924208867488 | 0.999997914989212 | 0.999997914989212 | THY1/HMGB3/TNFRSF4/SPN/PARP3/TCF7/PRDM1/ADAM | 39 | FALSE | FALSE |
| robust_up | BP | GO:0050673 | epithelial cell proliferation | 29/1235 | 308/10880 | 0.882511442975115 | 0.999997914989212 | 0.999997914989212 | SEMA5A/BAX/JAML/APOA1/CCND1/HPN/MAGED1/PRD | 29 | FALSE | FALSE |
| robust_up | BP | GO:0070085 | glycosylation | 13/1235 | 150/10880 | 0.882791012179801 | 0.999997914989212 | 0.999997914989212 | EXT1/DPM1/OST4/NAGPA/COG6/TUSC3/EXTL1/B3GAL | 13 | FALSE | FALSE |
| robust_up | BP | GO:0003073 | regulation of systemic arterial blood pressure | 5/1235 | 66/10880 | 0.883049599004739 | 0.999997914989212 | 0.999997914989212 | NPPA/MME/TNNI3/APLN/IER3 | 5 | TRUE | FALSE |
| robust_up | BP | GO:0062208 | positive regulation of pattern recognition receptor sign | 5/1235 | 66/10880 | 0.883049599004739 | 0.999997914989212 | 0.999997914989212 | ATAT1/DDX60/ZCCHC3/RSAD2/DHX58 | 5 | FALSE | FALSE |
| robust_up | BP | GO:1904263 | positive regulation of TORC1 signaling | 5/1235 | 66/10880 | 0.883049599004739 | 0.999997914989212 | 0.999997914989212 | SESN2/PRMT1/RBX1/USP4/LAMTOR4 | 5 | FALSE | FALSE |
| robust_up | BP | GO:0007204 | positive regulation of cytosolic calcium ion concentratio | 6/1235 | 77/10880 | 0.883391427601587 | 0.999997914989212 | 0.999997914989212 | BAX/NOS1/CIB2/ESR1/BAK1/CACNB3 | 6 | FALSE | FALSE |
| robust_up | BP | GO:0044770 | cell cycle phase transition | 40/1235 | 414/10880 | 0.883468749235413 | 0.999997914989212 | 0.999997914989212 | CCND1/BRSK1/FBXO4/RPS27L/PRMT2/PKIA/DACT1/MA[illegible] | 40 | FALSE | FALSE |
| robust_up | BP | GO:1904951 | positive regulation of establishment of protein localizati | 22/1235 | 240/10880 | 0.88374714467661 | 0.999997914989212 | 0.999997914989212 | SORL1/VSNL1/DYNLL1/NR0B2/ADAM8/XPO4/OAZ2/PAK | 22 | FALSE | FALSE |

| set | ONTOLOGY | ID | Description | GeneRatio | BgRatio | pvalue | p.adjust | qvalue | geneID | Count | contains_NPPA | contains_NPPB |
|---|---|---|---|---|---|---|---|---|---|---|---|---|
| robust_up | BP | GO:0043467 | regulation of generation of precursor metabolites and e | 9/1235 | 109/10880 | 0.883946148867806 | 0.999997914989212 | 0.999997914989212 | PPP1R3C/OAS1/GHITM/UQCC2/UCHL1/IER3/POMC/CCN | 9 | FALSE | FALSE |
| robust_up | BP | GO:0021675 | nerve development | 4/1235 | 55/10880 | 0.884770094411395 | 0.999997914989212 | 0.999997914989212 | EXT1/ITGA4/B4GALNT1/SLITRK6 | 4 | FALSE | FALSE |
| robust_up | BP | GO:0030199 | collagen fibril organization | 4/1235 | 55/10880 | 0.884770094411395 | 0.999997914989212 | 0.999997914989212 | EXT1/VIPAS39/EFEMP2/COL14A1 | 4 | FALSE | FALSE |
| robust_up | BP | GO:0032945 | negative regulation of mononuclear cell proliferation | 4/1235 | 55/10880 | 0.884770094411395 | 0.999997914989212 | 0.999997914989212 | SPN/INPP5D/TSPAN32/GNRH1 | 4 | FALSE | FALSE |
| robust_up | BP | GO:0071709 | membrane assembly | 4/1235 | 55/10880 | 0.884770094411395 | 0.999997914989212 | 0.999997914989212 | REEP4/HDAC3/NSFL1C/UBE2I | 4 | FALSE | FALSE |
| robust_up | BP | GO:0090307 | mitotic spindle assembly | 4/1235 | 55/10880 | 0.884770094411395 | 0.999997914989212 | 0.999997914989212 | MZT1/WRAP73/CEP192/CCSAP | 4 | FALSE | FALSE |
| robust_up | BP | GO:0097009 | energy homeostasis | 4/1235 | 55/10880 | 0.884770094411395 | 0.999997914989212 | 0.999997914989212 | SORL1/FMO4/IRX3/OMA1 | 4 | FALSE | FALSE |
| robust_up | BP | GO:0009137 | purine nucleoside diphosphate catabolic process | 7/1235 | 88/10880 | 0.884967816866553 | 0.999997914989212 | 0.999997914989212 | XPO4/PFKL/GAPDH/UCHL1/IER3/MFSD8/NT5E | 7 | FALSE | FALSE |
| robust_up | BP | GO:0009181 | purine ribonucleoside diphosphate catabolic process | 7/1235 | 88/10880 | 0.884967816866553 | 0.999997914989212 | 0.999997914989212 | XPO4/PFKL/GAPDH/UCHL1/IER3/MFSD8/NT5E | 7 | FALSE | FALSE |
| robust_up | BP | GO:0046683 | response to organophosphorus | 7/1235 | 88/10880 | 0.884967816866553 | 0.999997914989212 | 0.999997914989212 | P2RX6/CIB2/SOD1/PENK/NT5E/SLC26A6/SRD5A1 | 7 | FALSE | FALSE |
| robust_up | BP | GO:0043269 | regulation of monoatomic ion transport | 24/1235 | 260/10880 | 0.885325756725482 | 0.999997914989212 | 0.999997914989212 | SCN2B/BAX/CAMK2B/NPPA/THY1/CRBN/CXCL9/EPB41/ | 24 | TRUE | FALSE |
| robust_up | BP | GO:0048598 | embryonic morphogenesis | 39/1235 | 405/10880 | 0.885358073324464 | 0.999997914989212 | 0.999997914989212 | BAX/PRKACB/EXT1/APOA1/IRX5/HPN/BLOC1S5/ITGA4/ | 39 | FALSE | FALSE |
| robust_up | BP | GO:0001946 | lymphangiogenesis | 1/1235 | 18/10880 | 0.885886465541442 | 0.999997914989212 | 0.999997914989212 | VEGFC | 1 | FALSE | FALSE |
| robust_up | BP | GO:0002066 | columnar/cuboidal epithelial cell development | 1/1235 | 18/10880 | 0.885886465541442 | 0.999997914989212 | 0.999997914989212 | PRDM1 | 1 | FALSE | FALSE |
| robust_up | BP | GO:0006896 | Golgi to vacuole transport | 1/1235 | 18/10880 | 0.885886465541442 | 0.999997914989212 | 0.999997914989212 | VPS52 | 1 | FALSE | FALSE |
| robust_up | BP | GO:0009127 | purine nucleoside monophosphate biosynthetic process | 1/1235 | 18/10880 | 0.885886465541442 | 0.999997914989212 | 0.999997914989212 | HPRT1 | 1 | FALSE | FALSE |
| robust_up | BP | GO:0009301 | snRNA transcription | 1/1235 | 18/10880 | 0.885886465541442 | 0.999997914989212 | 0.999997914989212 | SNAPC3 | 1 | FALSE | FALSE |
| robust_up | BP | GO:0010669 | epithelial structure maintenance | 1/1235 | 18/10880 | 0.885886465541442 | 0.999997914989212 | 0.999997914989212 | MKS1 | 1 | FALSE | FALSE |
| robust_up | BP | GO:0016556 | mRNA modification | 1/1235 | 18/10880 | 0.885886465541442 | 0.999997914989212 | 0.999997914989212 | TRUB1 | 1 | FALSE | FALSE |
| robust_up | BP | GO:0021697 | cerebellar cortex formation | 1/1235 | 18/10880 | 0.885886465541442 | 0.999997914989212 | 0.999997914989212 | TTLL1 | 1 | FALSE | FALSE |
| robust_up | BP | GO:0030194 | positive regulation of blood coagulation | 1/1235 | 18/10880 | 0.885886465541442 | 0.999997914989212 | 0.999997914989212 | F3 | 1 | FALSE | FALSE |
| robust_up | BP | GO:0030813 | positive regulation of nucleotide catabolic process | 1/1235 | 18/10880 | 0.885886465541442 | 0.999997914989212 | 0.999997914989212 | UCHL1 | 1 | FALSE | FALSE |
| robust_up | BP | GO:0033123 | positive regulation of purine nucleotide catabolic proces | 1/1235 | 18/10880 | 0.885886465541442 | 0.999997914989212 | 0.999997914989212 | UCHL1 | 1 | FALSE | FALSE |
| robust_up | BP | GO:0035303 | regulation of dephosphorylation | 1/1235 | 18/10880 | 0.885886465541442 | 0.999997914989212 | 0.999997914989212 | CDK5RAP3 | 1 | FALSE | FALSE |
| robust_up | BP | GO:0036480 | neuron intrinsic apoptotic signaling pathway in response | 1/1235 | 18/10880 | 0.885886465541442 | 0.999997914989212 | 0.999997914989212 | FZD1 | 1 | FALSE | FALSE |
| robust_up | BP | GO:0042953 | lipoprotein transport | 1/1235 | 18/10880 | 0.885886465541442 | 0.999997914989212 | 0.999997914989212 | UNC119 | 1 | FALSE | FALSE |
| robust_up | BP | GO:0045542 | positive regulation of cholesterol biosynthetic process | 1/1235 | 18/10880 | 0.885886465541442 | 0.999997914989212 | 0.999997914989212 | FGF1 | 1 | FALSE | FALSE |
| robust_up | BP | GO:0045589 | regulation of regulatory T cell differentiation | 1/1235 | 18/10880 | 0.885886465541442 | 0.999997914989212 | 0.999997914989212 | MDK | 1 | FALSE | FALSE |
| robust_up | BP | GO:0045821 | positive regulation of glycolytic process | 1/1235 | 18/10880 | 0.885886465541442 | 0.999997914989212 | 0.999997914989212 | UCHL1 | 1 | FALSE | FALSE |
| robust_up | BP | GO:0045945 | positive regulation of transcription by RNA polymerase II | 1/1235 | 18/10880 | 0.885886465541442 | 0.999997914989212 | 0.999997914989212 | INHBA | 1 | FALSE | FALSE |
| robust_up | BP | GO:0046639 | negative regulation of alpha-beta T cell differentiation | 1/1235 | 18/10880 | 0.885886465541442 | 0.999997914989212 | 0.999997914989212 | LGALS1 | 1 | FALSE | FALSE |
| robust_up | BP | GO:0046831 | regulation of RNA export from nucleus | 1/1235 | 18/10880 | 0.885886465541442 | 0.999997914989212 | 0.999997914989212 | KHDRBS1 | 1 | FALSE | FALSE |
| robust_up | BP | GO:0048265 | response to pain | 1/1235 | 18/10880 | 0.885886465541442 | 0.999997914989212 | 0.999997914989212 | ATAT1 | 1 | FALSE | FALSE |
| robust_up | BP | GO:0051900 | regulation of mitochondrial depolarization | 1/1235 | 18/10880 | 0.885886465541442 | 0.999997914989212 | 0.999997914989212 | IFI6 | 1 | FALSE | FALSE |
| robust_up | BP | GO:0060441 | epithelial tube branching involved in lung morphogenesi | 1/1235 | 18/10880 | 0.885886465541442 | 0.999997914989212 | 0.999997914989212 | EXT1 | 1 | FALSE | FALSE |
| robust_up | BP | GO:0070861 | regulation of protein exit from endoplasmic reticulum | 1/1235 | 18/10880 | 0.885886465541442 | 0.999997914989212 | 0.999997914989212 | SORL1 | 1 | FALSE | FALSE |
| robust_up | BP | GO:0071514 | genomic imprinting | 1/1235 | 18/10880 | 0.885886465541442 | 0.999997914989212 | 0.999997914989212 | DIRAS3 | 1 | FALSE | FALSE |
| robust_up | BP | GO:0090183 | regulation of kidney development | 1/1235 | 18/10880 | 0.885886465541442 | 0.999997914989212 | 0.999997914989212 | MAGED1 | 1 | FALSE | FALSE |
| robust_up | BP | GO:0097284 | hepatocyte apoptotic process | 1/1235 | 18/10880 | 0.885886465541442 | 0.999997914989212 | 0.999997914989212 | CASP6 | 1 | FALSE | FALSE |
| robust_up | BP | GO:0097320 | plasma membrane tubulation | 1/1235 | 18/10880 | 0.885886465541442 | 0.999997914989212 | 0.999997914989212 | BIN2 | 1 | FALSE | FALSE |
| robust_up | BP | GO:0106120 | positive regulation of sterol biosynthetic process | 1/1235 | 18/10880 | 0.885886465541442 | 0.999997914989212 | 0.999997914989212 | FGF1 | 1 | FALSE | FALSE |
| robust_up | BP | GO:1900048 | positive regulation of hemostasis | 1/1235 | 18/10880 | 0.885886465541442 | 0.999997914989212 | 0.999997914989212 | F3 | 1 | FALSE | FALSE |
| robust_up | BP | GO:1901071 | glucosamine-containing compound metabolic process | 1/1235 | 18/10880 | 0.885886465541442 | 0.999997914989212 | 0.999997914989212 | GNPDA1 | 1 | FALSE | FALSE |
| robust_up | BP | GO:1901381 | positive regulation of potassium ion transmembrane tra | 1/1235 | 18/10880 | 0.885886465541442 | 0.999997914989212 | 0.999997914989212 | NPPA | 1 | TRUE | FALSE |
| robust_up | BP | GO:2000463 | positive regulation of excitatory postsynaptic potential | 1/1235 | 18/10880 | 0.885886465541442 | 0.999997914989212 | 0.999997914989212 | RGS4 | 1 | FALSE | FALSE |
| robust_up | BP | GO:2000810 | regulation of bicellular tight junction assembly | 1/1235 | 18/10880 | 0.885886465541442 | 0.999997914989212 | 0.999997914989212 | NPHP1 | 1 | FALSE | FALSE |
| robust_up | BP | GO:2001135 | regulation of endocytic recycling | 1/1235 | 18/10880 | 0.885886465541442 | 0.999997914989212 | 0.999997914989212 | SORL1 | 1 | FALSE | FALSE |
| robust_up | BP | GO:0031344 | regulation of cell projection organization | 48/1235 | 491/10880 | 0.886340944183817 | 0.999997914989212 | 0.999997914989212 | SEMA5A/RGS2/CAMK2B/SERPINI1/THY1/BRSK1/MAP6/[illegible] | 48 | FALSE | FALSE |
| robust_up | BP | GO:0006790 | sulfur compound metabolic process | 18/1235 | 201/10880 | 0.886409238332757 | 0.999997914989212 | 0.999997914989212 | HSD17B12/EXT1/BPNT1/PPCS/ACOT1/ACSL6/GAL3ST3/ | 18 | FALSE | FALSE |
| robust_up | BP | GO:0034612 | response to tumor necrosis factor | 16/1235 | 181/10880 | 0.886428937621958 | 0.999997914989212 | 0.999997914989212 | EXT1/APOA1/ZNF268/TNFRSF4/EDA2R/GBP1/CCDC3/N[illegible] | 16 | FALSE | FALSE |
| robust_up | BP | GO:0005996 | monosaccharide metabolic process | 19/1235 | 211/10880 | 0.886642370523377 | 0.999997914989212 | 0.999997914989212 | ACADM/PFKL/GAL3ST3/OAS1/MPI/SLC25A11/GAPDH/S[illegible] | 19 | FALSE | FALSE |
| robust_up | BP | GO:1901888 | regulation of cell junction assembly | 19/1235 | 211/10880 | 0.886642370523377 | 0.999997914989212 | 0.999997914989212 | COLQ/THY1/COL16A1/LIN7B/IL1RAP/NPHP1/FZD1/IRX | 19 | FALSE | FALSE |
| robust_up | BP | GO:0002237 | response to molecule of bacterial origin | 20/1235 | 221/10880 | 0.887006430959419 | 0.999997914989212 | 0.999997914989212 | PABPN1/CXCL9/CMPK2/DIO2/NOS1/ADH5/B2M/PRDX3/ | 20 | FALSE | FALSE |
| robust_up | BP | GO:0071675 | regulation of mononuclear cell migration | 8/1235 | 99/10880 | 0.887301583035424 | 0.999997914989212 | 0.999997914989212 | JAM3/IL34/SPN/ADAM8/ITGA4/C1QBP/MDK/LGMN | 8 | FALSE | FALSE |
| robust_up | BP | GO:0017015 | regulation of transforming growth factor beta receptor | 10/1235 | 120/10880 | 0.887420945029722 | 0.999997914989212 | 0.999997914989212 | MYOCD/PMEPA1/RASL11B/ASPN/HTRA1/DAND5/MEN1 | 10 | FALSE | FALSE |
| robust_up | BP | GO:0016052 | carbohydrate catabolic process | 12/1235 | 141/10880 | 0.889375610294649 | 0.999997914989212 | 0.999997914989212 | XPO4/PFKL/MPI/GAPDH/UCHL1/IER3/MFSD8/GLB1L/RB | 12 | FALSE | FALSE |
| robust_up | BP | GO:0050866 | negative regulation of cell activation | 12/1235 | 141/10880 | 0.889375610294649 | 0.999997914989212 | 0.999997914989212 | HMGB3/SPN/PARP3/INPP5D/RHBDD3/PTPRC/TSPAN32/ | 12 | FALSE | FALSE |
| robust_up | BP | GO:0030521 | androgen receptor signaling pathway | 3/1235 | 44/10880 | 0.890105681262765 | 0.999997914989212 | 0.999997914989212 | TRIM68/PRMT2/PMEPA1 | 3 | FALSE | FALSE |
| robust_up | BP | GO:0038084 | vascular endothelial growth factor signaling pathway | 3/1235 | 44/10880 | 0.890105681262765 | 0.999997914989212 | 0.999997914989212 | SMOC2/TSPAN32/VEGFC | 3 | FALSE | FALSE |
| robust_up | BP | GO:0050830 | defense response to Gram-positive bacterium | 3/1235 | 44/10880 | 0.890105681262765 | 0.999997914989212 | 0.999997914989212 | B2M/HMGB2/NOD1 | 3 | FALSE | FALSE |
| robust_up | BP | GO:0050881 | musculoskeletal movement | 3/1235 | 44/10880 | 0.890105681262765 | 0.999997914989212 | 0.999997914989212 | TNNI3/TNNI1/TNNT3 | 3 | FALSE | FALSE |
| robust_up | BP | GO:2000351 | regulation of endothelial cell apoptotic process | 3/1235 | 44/10880 | 0.890105681262765 | 0.999997914989212 | 0.999997914989212 | SEMA5A/ITGA4/F3 | 3 | FALSE | FALSE |

| set | ONTOLOGY | ID | Description | GeneRatio | BgRatio | pvalue | p.adjust | qvalue | geneID | Count | contains_NPPA | contains_NPPB |
|---|---|---|---|---|---|---|---|---|---|---|---|---|
| robust_up | BP | GO:0007389 | pattern specification process | 25/1235 | 271/10880 | 0.890225150901869 | 0.999997914989212 | 0.999997914989212 | EXT1/DPCD/TTC8/DYNC2LI1/CCDC40/NLE1/MKS1/IRX3 | 25 | FALSE | FALSE |
| robust_up | BP | GO:0043255 | regulation of carbohydrate biosynthetic process | 6/1235 | 78/10880 | 0.890601567262352 | 0.999997914989212 | 0.999997914989212 | PPP1R3C/ACADM/SIRT7/SESN2/NR3C1/SNCA | 6 | FALSE | FALSE |
| robust_up | BP | GO:0003170 | heart valve development | 5/1235 | 67/10880 | 0.89078156394525 | 0.999997914989212 | 0.999997914989212 | NPPA/PRDM1/MEF2C/MDM4/TBX5 | 5 | TRUE | FALSE |
| robust_up | BP | GO:0072523 | purine-containing compound catabolic process | 11/1235 | 131/10880 | 0.891019057865967 | 0.999997914989212 | 0.999997914989212 | HPRT1/DNPH1/XPO4/PFKL/GAPDH/UCHL1/IER3/ADA2/ | 11 | FALSE | FALSE |
| robust_up | BP | GO:0098813 | nuclear chromosome segregation | 19/1235 | 212/10880 | 0.891126934541816 | 0.999997914989212 | 0.999997914989212 | MZT1/SKA2/EML4/MAD2L1/AGO4/SIRT7/KIF22/CDC23 | 19 | FALSE | FALSE |
| robust_up | BP | GO:0014706 | striated muscle tissue development | 30/1235 | 320/10880 | 0.891222501564746 | 0.999997914989212 | 0.999997914989212 | HDAC9/GPCPD1/MYOCD/RGS2/NPPA/FHOD3/MYL2/TN[illegible] | 30 | TRUE | FALSE |
| robust_up | BP | GO:0001704 | formation of primary germ layer | 7/1235 | 89/10880 | 0.891694567607935 | 0.999997914989212 | 0.999997914989212 | ITGA4/COL7A1/WLS/MMP15/INHBA/FZD7/ITGA2 | 7 | FALSE | FALSE |
| robust_up | BP | GO:0010975 | regulation of neuron projection development | 31/1235 | 330/10880 | 0.892308021609927 | 0.999997914989212 | 0.999997914989212 | SEMA5A/RGS2/CAMK2B/SERPINI1/THY1/BRSK1/MAP6/[illegible] | 31 | FALSE | FALSE |
| robust_up | BP | GO:0006473 | protein acetylation | 2/1235 | 32/10880 | 0.892481197760658 | 0.999997914989212 | 0.999997914989212 | ATAT1/NAA10 | 2 | FALSE | FALSE |
| robust_up | BP | GO:0015844 | monoamine transport | 2/1235 | 32/10880 | 0.892481197760658 | 0.999997914989212 | 0.999997914989212 | NOS1/SNCA | 2 | FALSE | FALSE |
| robust_up | BP | GO:0035850 | epithelial cell differentiation involved in kidney develop | 2/1235 | 32/10880 | 0.892481197760658 | 0.999997914989212 | 0.999997914989212 | EXT1/MEF2C | 2 | FALSE | FALSE |
| robust_up | BP | GO:0042307 | positive regulation of protein import into nucleus | 2/1235 | 32/10880 | 0.892481197760658 | 0.999997914989212 | 0.999997914989212 | HDAC3/DMAP1 | 2 | FALSE | FALSE |
| robust_up | BP | GO:0043029 | T cell homeostasis | 2/1235 | 32/10880 | 0.892481197760658 | 0.999997914989212 | 0.999997914989212 | BAX/GPAM | 2 | FALSE | FALSE |
| robust_up | BP | GO:0043537 | negative regulation of blood vessel endothelial cell migr | 2/1235 | 32/10880 | 0.892481197760658 | 0.999997914989212 | 0.999997914989212 | GADD45A/MEF2C | 2 | FALSE | FALSE |
| robust_up | BP | GO:0043647 | inositol phosphate metabolic process | 2/1235 | 32/10880 | 0.892481197760658 | 0.999997914989212 | 0.999997914989212 | SCP2/SNCA | 2 | FALSE | FALSE |
| robust_up | BP | GO:0045576 | mast cell activation | 2/1235 | 32/10880 | 0.892481197760658 | 0.999997914989212 | 0.999997914989212 | PTGDS/KIT | 2 | FALSE | FALSE |
| robust_up | BP | GO:0048512 | circadian behavior | 2/1235 | 32/10880 | 0.892481197760658 | 0.999997914989212 | 0.999997914989212 | PTGDS/MTA1 | 2 | FALSE | FALSE |
| robust_up | BP | GO:0051101 | regulation of DNA binding | 2/1235 | 32/10880 | 0.892481197760658 | 0.999997914989212 | 0.999997914989212 | EDF1/SUMO1 | 2 | FALSE | FALSE |
| robust_up | BP | GO:0097178 | ruffle assembly | 2/1235 | 32/10880 | 0.892481197760658 | 0.999997914989212 | 0.999997914989212 | PIP5K1A/EVL | 2 | FALSE | FALSE |
| robust_up | BP | GO:1902305 | regulation of sodium ion transmembrane transport | 2/1235 | 32/10880 | 0.892481197760658 | 0.999997914989212 | 0.999997914989212 | NOS1/FXYD1 | 2 | FALSE | FALSE |
| robust_up | BP | GO:0048729 | tissue morphogenesis | 42/1235 | 436/10880 | 0.89290400525067 | 0.999997914989212 | 0.999997914989212 | PRKACB/EXT1/MYL2/BRSK1/TTC8/TNNI3/TNNI1/MAGED | 42 | FALSE | FALSE |
| robust_up | BP | GO:0003179 | heart valve morphogenesis | 4/1235 | 56/10880 | 0.893043759013257 | 0.999997914989212 | 0.999997914989212 | NPPA/MEF2C/MDM4/TBX5 | 4 | TRUE | FALSE |
| robust_up | BP | GO:0006611 | protein export from nucleus | 4/1235 | 56/10880 | 0.893043759013257 | 0.999997914989212 | 0.999997914989212 | RANBP17/XPO4/SIRT7/HDAC3 | 4 | FALSE | FALSE |
| robust_up | BP | GO:0046323 | D-glucose import | 4/1235 | 56/10880 | 0.893043759013257 | 0.999997914989212 | 0.999997914989212 | CLTCL1/SLC25A27/SLC2A11/SESN2 | 4 | FALSE | FALSE |
| robust_up | BP | GO:1901264 | carbohydrate derivative transport | 4/1235 | 56/10880 | 0.893043759013257 | 0.999997914989212 | 0.999997914989212 | SLC37A1/GUK1/SLC50A1/SLC35A5 | 4 | FALSE | FALSE |
| robust_up | BP | GO:1903844 | regulation of cellular response to transforming growth f | 10/1235 | 121/10880 | 0.893182850335659 | 0.999997914989212 | 0.999997914989212 | MYOCD/PMEPA1/RASL11B/ASPN/HTRA1/DAND5/MEN1 | 10 | FALSE | FALSE |
| robust_up | BP | GO:0006446 | regulation of translational initiation | 8/1235 | 100/10880 | 0.893586513912672 | 0.999997914989212 | 0.999997914989212 | HSPB1/IMPACT/KHDRBS1/EIF4A2/PRMT1/BZW2/USP4/ | 8 | FALSE | FALSE |
| robust_up | BP | GO:0050821 | protein stabilization | 18/1235 | 203/10880 | 0.895443737658221 | 0.999997914989212 | 0.999997914989212 | APOA1/PEX19/RABL3/SUMO1/PFDN2/GAPDH/RUVBL1/[illegible] | 18 | FALSE | FALSE |
| robust_up | BP | GO:0007033 | vacuole organization | 21/1235 | 233/10880 | 0.89591092869154 | 0.999997914989212 | 0.999997914989212 | EXT1/GABARAPL2/NAGPA/VIPAS39/TMEM9/B4GALNT1/ | 21 | FALSE | FALSE |
| robust_up | BP | GO:2000377 | regulation of reactive oxygen species metabolic process | 9/1235 | 111/10880 | 0.895984259555179 | 0.999997914989212 | 0.999997914989212 | SOD1/GADD45A/IER3/ZNF205/MPV17L/NDUFC2/PARL/[illegible] | 9 | FALSE | FALSE |
| robust_up | BP | GO:0050708 | regulation of protein secretion | 15/1235 | 173/10880 | 0.89642919755776 | 0.999997914989212 | 0.999997914989212 | VSNL1/DYNLL1/NR0B2/ADAM8/PFKL/RHBDD3/UQCC2/[illegible] | 15 | FALSE | FALSE |
| robust_up | BP | GO:0050808 | synapse organization | 38/1235 | 399/10880 | 0.897116929771659 | 0.999997914989212 | 0.999997914989212 | FRRS1L/CAMK2B/COLQ/COL4A5/LIN7B/IL1RAP/PCDHB1 | 38 | FALSE | FALSE |
| robust_up | BP | GO:0071695 | anatomical structure maturation | 14/1235 | 163/10880 | 0.897216435479617 | 0.999997914989212 | 0.999997914989212 | EXT1/IRX5/DLD/RAB24/SHB/TMEM79/SRRM4/FGFR3/SL | 14 | FALSE | FALSE |
| robust_up | BP | GO:0019751 | polyol metabolic process | 6/1235 | 79/10880 | 0.897429029482508 | 0.999997914989212 | 0.999997914989212 | PCBD2/QDPR/CYP2R1/SCP2/TKFC/SNCA | 6 | FALSE | FALSE |
| robust_up | BP | GO:0097306 | cellular response to alcohol | 6/1235 | 79/10880 | 0.897429029482508 | 0.999997914989212 | 0.999997914989212 | RECQL5/OSBPL7/TP53INP1/INHBA/SLC23A2/ADCY7 | 6 | FALSE | FALSE |
| robust_up | BP | GO:0005975 | carbohydrate metabolic process | 41/1235 | 428/10880 | 0.897744561548438 | 0.999997914989212 | 0.999997914989212 | EXT1/PPP1R3C/NAGPA/ACADM/CHST10/XPO4/PFKL/B4[illegible] | 41 | FALSE | FALSE |
| robust_up | BP | GO:0006094 | gluconeogenesis | 5/1235 | 68/10880 | 0.898069078153852 | 0.999997914989212 | 0.999997914989212 | ACADM/SLC25A11/SIRT7/SESN2/NR3C1 | 5 | FALSE | FALSE |
| robust_up | BP | GO:0007091 | metaphase/anaphase transition of mitotic cell cycle | 5/1235 | 68/10880 | 0.898069078153852 | 0.999997914989212 | 0.999997914989212 | MAD2L1/CDC23/SMARCE1/CCNB1/BRD7 | 5 | FALSE | FALSE |
| robust_up | BP | GO:0033143 | regulation of intracellular steroid hormone receptor sig | 5/1235 | 68/10880 | 0.898069078153852 | 0.999997914989212 | 0.999997914989212 | TRIM68/PRMT2/PAK1/CRY2/SKP2 | 5 | FALSE | FALSE |
| robust_up | BP | GO:0043242 | negative regulation of protein-containing complex disas | 5/1235 | 68/10880 | 0.898069078153852 | 0.999997914989212 | 0.999997914989212 | MID1/CIB1/ARHGEF2/BBOF1/SPECC1L | 5 | FALSE | FALSE |
| robust_up | BP | GO:0048488 | synaptic vesicle endocytosis | 5/1235 | 68/10880 | 0.898069078153852 | 0.999997914989212 | 0.999997914989212 | AP3M2/MX2/MX1/SNCA/BIN1 | 5 | FALSE | FALSE |
| robust_up | BP | GO:0046031 | ADP metabolic process | 7/1235 | 90/10880 | 0.898086758158567 | 0.999997914989212 | 0.999997914989212 | XPO4/PFKL/GAPDH/UCHL1/IER3/MFSD8/NT5E | 7 | FALSE | FALSE |
| robust_up | BP | GO:0000028 | ribosomal small subunit assembly | 1/1235 | 19/10880 | 0.898861075655263 | 0.999997914989212 | 0.999997914989212 | RPS27L | 1 | FALSE | FALSE |
| robust_up | BP | GO:0001919 | regulation of receptor recycling | 1/1235 | 19/10880 | 0.898861075655263 | 0.999997914989212 | 0.999997914989212 | SNCA | 1 | FALSE | FALSE |
| robust_up | BP | GO:0002052 | positive regulation of neuroblast proliferation | 1/1235 | 19/10880 | 0.898861075655263 | 0.999997914989212 | 0.999997914989212 | VEGFC | 1 | FALSE | FALSE |
| robust_up | BP | GO:0002433 | immune response-regulating cell surface receptor signal | 1/1235 | 19/10880 | 0.898861075655263 | 0.999997914989212 | 0.999997914989212 | PAK1 | 1 | FALSE | FALSE |
| robust_up | BP | GO:0006607 | NLS-bearing protein import into nucleus | 1/1235 | 19/10880 | 0.898861075655263 | 0.999997914989212 | 0.999997914989212 | NUP54 | 1 | FALSE | FALSE |
| robust_up | BP | GO:0008156 | negative regulation of DNA replication | 1/1235 | 19/10880 | 0.898861075655263 | 0.999997914989212 | 0.999997914989212 | DYNLL1 | 1 | FALSE | FALSE |
| robust_up | BP | GO:0016078 | tRNA decay | 1/1235 | 19/10880 | 0.898861075655263 | 0.999997914989212 | 0.999997914989212 | SLFN13 | 1 | FALSE | FALSE |
| robust_up | BP | GO:0017158 | regulation of calcium ion-dependent exocytosis | 1/1235 | 19/10880 | 0.898861075655263 | 0.999997914989212 | 0.999997914989212 | SCAMP5 | 1 | FALSE | FALSE |
| robust_up | BP | GO:0018198 | peptidyl-cysteine modification | 1/1235 | 19/10880 | 0.898861075655263 | 0.999997914989212 | 0.999997914989212 | GAPDH | 1 | FALSE | FALSE |
| robust_up | BP | GO:0019934 | cGMP-mediated signaling | 1/1235 | 19/10880 | 0.898861075655263 | 0.999997914989212 | 0.999997914989212 | NPPA | 1 | TRUE | FALSE |
| robust_up | BP | GO:0031639 | plasminogen activation | 1/1235 | 19/10880 | 0.898861075655263 | 0.999997914989212 | 0.999997914989212 | HPN | 1 | FALSE | FALSE |
| robust_up | BP | GO:0032239 | regulation of nucleobase-containing compound transpor | 1/1235 | 19/10880 | 0.898861075655263 | 0.999997914989212 | 0.999997914989212 | KHDRBS1 | 1 | FALSE | FALSE |
| robust_up | BP | GO:0032986 | protein-DNA complex disassembly | 1/1235 | 19/10880 | 0.898861075655263 | 0.999997914989212 | 0.999997914989212 | SMARCE1 | 1 | FALSE | FALSE |
| robust_up | BP | GO:0033233 | regulation of protein sumoylation | 1/1235 | 19/10880 | 0.898861075655263 | 0.999997914989212 | 0.999997914989212 | HMG20A | 1 | FALSE | FALSE |
| robust_up | BP | GO:0034368 | protein-lipid complex remodeling | 1/1235 | 19/10880 | 0.898861075655263 | 0.999997914989212 | 0.999997914989212 | APOA1 | 1 | FALSE | FALSE |
| robust_up | BP | GO:0034369 | plasma lipoprotein particle remodeling | 1/1235 | 19/10880 | 0.898861075655263 | 0.999997914989212 | 0.999997914989212 | APOA1 | 1 | FALSE | FALSE |
| robust_up | BP | GO:0034695 | response to prostaglandin E | 1/1235 | 19/10880 | 0.898861075655263 | 0.999997914989212 | 0.999997914989212 | GNRH1 | 1 | FALSE | FALSE |
| robust_up | BP | GO:0035313 | wound healing, spreading of epidermal cells | 1/1235 | 19/10880 | 0.898861075655263 | 0.999997914989212 | 0.999997914989212 | PHLDB2 | 1 | FALSE | FALSE |
| robust_up | BP | GO:0038095 | Fc-epsilon receptor signaling pathway | 1/1235 | 19/10880 | 0.898861075655263 | 0.999997914989212 | 0.999997914989212 | MAPK10 | 1 | FALSE | FALSE |
| robust_up | BP | GO:0038096 | Fc-gamma receptor signaling pathway involved in phago | 1/1235 | 19/10880 | 0.898861075655263 | 0.999997914989212 | 0.999997914989212 | PAK1 | 1 | FALSE | FALSE |

| set | ONTOLOGY | ID | Description | GeneRatio | BgRatio | pvalue | p.adjust | qvalue | geneID | Count | contains_NPPA | contains_NPPB |
|---|---|---|---|---|---|---|---|---|---|---|---|---|
| robust_up | BP | GO:0038203 | TORC2 signaling | 1/1235 | 19/10880 | 0.898861075655263 | 0.999997914989212 | 0.999997914989212 | TRAF2 | 1 | FALSE | FALSE |
| robust_up | BP | GO:0044872 | lipoprotein localization | 1/1235 | 19/10880 | 0.898861075655263 | 0.999997914989212 | 0.999997914989212 | UNC119 | 1 | FALSE | FALSE |
| robust_up | BP | GO:0045066 | regulatory T cell differentiation | 1/1235 | 19/10880 | 0.898861075655263 | 0.999997914989212 | 0.999997914989212 | MDK | 1 | FALSE | FALSE |
| robust_up | BP | GO:0046782 | regulation of viral transcription | 1/1235 | 19/10880 | 0.898861075655263 | 0.999997914989212 | 0.999997914989212 | MDFIC | 1 | FALSE | FALSE |
| robust_up | BP | GO:0050857 | positive regulation of antigen receptor-mediated signal | 1/1235 | 19/10880 | 0.898861075655263 | 0.999997914989212 | 0.999997914989212 | PTPRC | 1 | FALSE | FALSE |
| robust_up | BP | GO:0051895 | negative regulation of focal adhesion assembly | 1/1235 | 19/10880 | 0.898861075655263 | 0.999997914989212 | 0.999997914989212 | PHLDB2 | 1 | FALSE | FALSE |
| robust_up | BP | GO:0060479 | lung cell differentiation | 1/1235 | 19/10880 | 0.898861075655263 | 0.999997914989212 | 0.999997914989212 | RBBP9 | 1 | FALSE | FALSE |
| robust_up | BP | GO:0060487 | lung epithelial cell differentiation | 1/1235 | 19/10880 | 0.898861075655263 | 0.999997914989212 | 0.999997914989212 | RBBP9 | 1 | FALSE | FALSE |
| robust_up | BP | GO:0060512 | prostate gland morphogenesis | 1/1235 | 19/10880 | 0.898861075655263 | 0.999997914989212 | 0.999997914989212 | ESR1 | 1 | FALSE | FALSE |
| robust_up | BP | GO:0060740 | prostate gland epithelium morphogenesis | 1/1235 | 19/10880 | 0.898861075655263 | 0.999997914989212 | 0.999997914989212 | ESR1 | 1 | FALSE | FALSE |
| robust_up | BP | GO:0061450 | trophoblast cell migration | 1/1235 | 19/10880 | 0.898861075655263 | 0.999997914989212 | 0.999997914989212 | C1QBP | 1 | FALSE | FALSE |
| robust_up | BP | GO:0061621 | canonical glycolysis | 1/1235 | 19/10880 | 0.898861075655263 | 0.999997914989212 | 0.999997914989212 | PFKL | 1 | FALSE | FALSE |
| robust_up | BP | GO:0061709 | reticulophagy | 1/1235 | 19/10880 | 0.898861075655263 | 0.999997914989212 | 0.999997914989212 | CDK5RAP3 | 1 | FALSE | FALSE |
| robust_up | BP | GO:0061718 | glucose catabolic process to pyruvate | 1/1235 | 19/10880 | 0.898861075655263 | 0.999997914989212 | 0.999997914989212 | PFKL | 1 | FALSE | FALSE |
| robust_up | BP | GO:0071474 | cellular hyperosmotic response | 1/1235 | 19/10880 | 0.898861075655263 | 0.999997914989212 | 0.999997914989212 | ARHGEF2 | 1 | FALSE | FALSE |
| robust_up | BP | GO:0097107 | postsynaptic density assembly | 1/1235 | 19/10880 | 0.898861075655263 | 0.999997914989212 | 0.999997914989212 | IL1RAP | 1 | FALSE | FALSE |
| robust_up | BP | GO:0099149 | regulation of postsynaptic neurotransmitter receptor int | 1/1235 | 19/10880 | 0.898861075655263 | 0.999997914989212 | 0.999997914989212 | NCDN | 1 | FALSE | FALSE |
| robust_up | BP | GO:0110156 | mRNA methylguanosine-cap decapping | 1/1235 | 19/10880 | 0.898861075655263 | 0.999997914989212 | 0.999997914989212 | DCP2 | 1 | FALSE | FALSE |
| robust_up | BP | GO:0141198 | protein branched polyubiquitination | 1/1235 | 19/10880 | 0.898861075655263 | 0.999997914989212 | 0.999997914989212 | CDC23 | 1 | FALSE | FALSE |
| robust_up | BP | GO:0150118 | negative regulation of cell-substrate junction organizati | 1/1235 | 19/10880 | 0.898861075655263 | 0.999997914989212 | 0.999997914989212 | PHLDB2 | 1 | FALSE | FALSE |
| robust_up | BP | GO:1900037 | regulation of cellular response to hypoxia | 1/1235 | 19/10880 | 0.898861075655263 | 0.999997914989212 | 0.999997914989212 | NOL3 | 1 | FALSE | FALSE |
| robust_up | BP | GO:1905820 | positive regulation of chromosome separation | 1/1235 | 19/10880 | 0.898861075655263 | 0.999997914989212 | 0.999997914989212 | CDC23 | 1 | FALSE | FALSE |
| robust_up | BP | GO:2000001 | regulation of DNA damage checkpoint | 1/1235 | 19/10880 | 0.898861075655263 | 0.999997914989212 | 0.999997914989212 | FBXO4 | 1 | FALSE | FALSE |
| robust_up | BP | GO:0001707 | mesoderm formation | 3/1235 | 45/10880 | 0.8988752168119 | 0.999997914989212 | 0.999997914989212 | WLS/INHBA/ITGA2 | 3 | FALSE | FALSE |
| robust_up | BP | GO:0050879 | multicellular organismal movement | 3/1235 | 45/10880 | 0.8988752168119 | 0.999997914989212 | 0.999997914989212 | TNNI3/TNNI1/TNNT3 | 3 | FALSE | FALSE |
| robust_up | BP | GO:0051646 | mitochondrion localization | 3/1235 | 45/10880 | 0.8988752168119 | 0.999997914989212 | 0.999997914989212 | TSPAN9/UCHL1/TRAK1 | 3 | FALSE | FALSE |
| robust_up | BP | GO:1902895 | positive regulation of miRNA transcription | 3/1235 | 45/10880 | 0.8988752168119 | 0.999997914989212 | 0.999997914989212 | MYOCD/APLN/NR3C1 | 3 | FALSE | FALSE |
| robust_up | BP | GO:0002244 | hematopoietic progenitor cell differentiation | 8/1235 | 101/10880 | 0.899575296870992 | 0.999997914989212 | 0.999997914989212 | JAM3/EXT1/PTPRC/HERC6/INHBA/KIT/ZNHIT1/LMBR1L | 8 | FALSE | FALSE |
| robust_up | BP | GO:0045667 | regulation of osteoblast differentiation | 8/1235 | 101/10880 | 0.899575296870992 | 0.999997914989212 | 0.999997914989212 | ATRAID/FZD1/ACVR2A/VEGFC/HAND2/MEN1/MEF2C/C | 8 | FALSE | FALSE |
| robust_up | BP | GO:0050807 | regulation of synapse organization | 20/1235 | 224/10880 | 0.899741462685588 | 0.999997914989212 | 0.999997914989212 | CAMK2B/COLQ/LIN7B/IL1RAP/PLXNC1/FZD1/MAPRE3/K | 20 | FALSE | FALSE |
| robust_up | BP | GO:0030324 | lung development | 12/1235 | 143/10880 | 0.899742499479931 | 0.999997914989212 | 0.999997914989212 | MYOCD/EXT1/MME/CCDC40/ATXN1/CLCN2/HSD11B1/F | 12 | FALSE | FALSE |
| robust_up | BP | GO:1901136 | carbohydrate derivative catabolic process | 17/1235 | 194/10880 | 0.899968539534793 | 0.999997914989212 | 0.999997914989212 | UNG/HPRT1/DNPH1/XPO4/PFKL/TYMP/NT5M/GAPDH/U | 17 | FALSE | FALSE |
| robust_up | BP | GO:0000381 | regulation of alternative mRNA splicing, via spliceosome | 4/1235 | 57/10880 | 0.900791529191054 | 0.999997914989212 | 0.999997914989212 | KHDRBS1/SRRM4/RBM7/RBFOX1 | 4 | FALSE | FALSE |
| robust_up | BP | GO:0007589 | body fluid secretion | 4/1235 | 57/10880 | 0.900791529191054 | 0.999997914989212 | 0.999997914989212 | CCND1/APLN/OAS2/SLC22A4 | 4 | FALSE | FALSE |
| robust_up | BP | GO:0016126 | sterol biosynthetic process | 4/1235 | 57/10880 | 0.900791529191054 | 0.999997914989212 | 0.999997914989212 | APOA1/FGF1/MSMO1/ARV1 | 4 | FALSE | FALSE |
| robust_up | BP | GO:0035914 | skeletal muscle cell differentiation | 4/1235 | 57/10880 | 0.900791529191054 | 0.999997914989212 | 0.999997914989212 | MYOCD/UQCC2/MEF2C/CYP26B1 | 4 | FALSE | FALSE |
| robust_up | BP | GO:0050796 | regulation of insulin secretion | 9/1235 | 112/10880 | 0.901602051464136 | 0.999997914989212 | 0.999997914989212 | VSNL1/DYNLL1/NR0B2/PFKL/UQCC2/SIRT4/GPR27/PSM | 9 | FALSE | FALSE |
| robust_up | BP | GO:0031346 | positive regulation of cell projection organization | 26/1235 | 284/10880 | 0.902206894716442 | 0.999997914989212 | 0.999997914989212 | SEMA5A/RGS2/CAMK2B/SERPINI1/MAP6/RAPGEF6/PLX[illegible] | 26 | FALSE | FALSE |
| robust_up | BP | GO:0000460 | maturation of 5.8S rRNA | 2/1235 | 33/10880 | 0.902318697079223 | 0.999997914989212 | 0.999997914989212 | C1D/NSA2 | 2 | FALSE | FALSE |
| robust_up | BP | GO:0009409 | response to cold | 2/1235 | 33/10880 | 0.902318697079223 | 0.999997914989212 | 0.999997914989212 | SLC25A27/ACADM | 2 | FALSE | FALSE |
| robust_up | BP | GO:0014003 | oligodendrocyte development | 2/1235 | 33/10880 | 0.902318697079223 | 0.999997914989212 | 0.999997914989212 | TENM4/CLU | 2 | FALSE | FALSE |
| robust_up | BP | GO:0017156 | calcium-ion regulated exocytosis | 2/1235 | 33/10880 | 0.902318697079223 | 0.999997914989212 | 0.999997914989212 | SCAMP5/CADPS | 2 | FALSE | FALSE |
| robust_up | BP | GO:0021799 | cerebral cortex radially oriented cell migration | 2/1235 | 33/10880 | 0.902318697079223 | 0.999997914989212 | 0.999997914989212 | CCDC141/MBOAT7 | 2 | FALSE | FALSE |
| robust_up | BP | GO:0030851 | granulocyte differentiation | 2/1235 | 33/10880 | 0.902318697079223 | 0.999997914989212 | 0.999997914989212 | INPP5D/NKAP | 2 | FALSE | FALSE |
| robust_up | BP | GO:0031638 | zymogen activation | 2/1235 | 33/10880 | 0.902318697079223 | 0.999997914989212 | 0.999997914989212 | HPN/OMA1 | 2 | FALSE | FALSE |
| robust_up | BP | GO:0042088 | T-helper 1 type immune response | 2/1235 | 33/10880 | 0.902318697079223 | 0.999997914989212 | 0.999997914989212 | SPN/STAT4 | 2 | FALSE | FALSE |
| robust_up | BP | GO:0044786 | cell cycle DNA replication | 2/1235 | 33/10880 | 0.902318697079223 | 0.999997914989212 | 0.999997914989212 | RECQL5/MCM6 | 2 | FALSE | FALSE |
| robust_up | BP | GO:0046677 | response to antibiotic | 2/1235 | 33/10880 | 0.902318697079223 | 0.999997914989212 | 0.999997914989212 | MEF2C/SRD5A1 | 2 | FALSE | FALSE |
| robust_up | BP | GO:0048821 | erythrocyte development | 2/1235 | 33/10880 | 0.902318697079223 | 0.999997914989212 | 0.999997914989212 | LYAR/FLVCR1 | 2 | FALSE | FALSE |
| robust_up | BP | GO:0050994 | regulation of lipid catabolic process | 2/1235 | 33/10880 | 0.902318697079223 | 0.999997914989212 | 0.999997914989212 | SORL1/TYSND1 | 2 | FALSE | FALSE |
| robust_up | BP | GO:0051932 | synaptic transmission, GABAergic | 2/1235 | 33/10880 | 0.902318697079223 | 0.999997914989212 | 0.999997914989212 | GABRE/ALDH5A1 | 2 | FALSE | FALSE |
| robust_up | BP | GO:0060218 | hematopoietic stem cell differentiation | 2/1235 | 33/10880 | 0.902318697079223 | 0.999997914989212 | 0.999997914989212 | EXT1/LMBR1L | 2 | FALSE | FALSE |
| robust_up | BP | GO:0060391 | positive regulation of SMAD protein signal transduction | 2/1235 | 33/10880 | 0.902318697079223 | 0.999997914989212 | 0.999997914989212 | ACVR2A/INHBA | 2 | FALSE | FALSE |
| robust_up | BP | GO:0086004 | regulation of cardiac muscle cell contraction | 2/1235 | 33/10880 | 0.902318697079223 | 0.999997914989212 | 0.999997914989212 | SUMO1/BIN1 | 2 | FALSE | FALSE |
| robust_up | BP | GO:0097106 | postsynaptic density organization | 2/1235 | 33/10880 | 0.902318697079223 | 0.999997914989212 | 0.999997914989212 | IL1RAP/SLC30A1 | 2 | FALSE | FALSE |
| robust_up | BP | GO:1900087 | positive regulation of G1/S transition of mitotic cell cycle | 2/1235 | 33/10880 | 0.902318697079223 | 0.999997914989212 | 0.999997914989212 | CCND1/CCND2 | 2 | FALSE | FALSE |
| robust_up | BP | GO:2000179 | positive regulation of neural precursor cell proliferation | 2/1235 | 33/10880 | 0.902318697079223 | 0.999997914989212 | 0.999997914989212 | MDK/VEGFC | 2 | FALSE | FALSE |
| robust_up | BP | GO:2001257 | regulation of cation channel activity | 2/1235 | 33/10880 | 0.902318697079223 | 0.999997914989212 | 0.999997914989212 | SUMO1/CACNB3 | 2 | FALSE | FALSE |
| robust_up | BP | GO:0015850 | organic hydroxy compound transport | 13/1235 | 154/10880 | 0.903083593420328 | 0.999997914989212 | 0.999997914989212 | APOA1/VPS52/NOS1/OSBPL7/CLU/POMC/SLC44A2/SLC2 | 13 | FALSE | FALSE |
| robust_up | BP | GO:0046883 | regulation of hormone secretion | 13/1235 | 154/10880 | 0.903083593420328 | 0.999997914989212 | 0.999997914989212 | VSNL1/DYNLL1/NR0B2/PFKL/APLN/UQCC2/SIRT4/POMC | 13 | FALSE | FALSE |
| robust_up | BP | GO:0009134 | nucleoside diphosphate catabolic process | 7/1235 | 91/10880 | 0.904156080882499 | 0.999997914989212 | 0.999997914989212 | XPO4/PFKL/GAPDH/UCHL1/IER3/MFSD8/NT5E | 7 | FALSE | FALSE |
| robust_up | BP | GO:0009191 | ribonucleoside diphosphate catabolic process | 7/1235 | 91/10880 | 0.904156080882499 | 0.999997914989212 | 0.999997914989212 | XPO4/PFKL/GAPDH/UCHL1/IER3/MFSD8/NT5E | 7 | FALSE | FALSE |

| set | ONTOLOGY | ID | Description | GeneRatio | BgRatio | pvalue | p.adjust | qvalue | geneID | Count | contains_NPPA | contains_NPPB |
|---|---|---|---|---|---|---|---|---|---|---|---|---|
| robust_up | BP | GO:0031647 | regulation of protein stability | 29/1235 | 314/10880 | 0.904279566872282 | 0.999997914989212 | 0.999997914989212 | APOA1/PEX19/FBXO4/RABL3/SUMO1/DACT1/USP30/P | 29 | FALSE | FALSE |
| robust_up | BP | GO:1903532 | positive regulation of secretion by cell | 16/1235 | 185/10880 | 0.904713424664144 | 0.999997914989212 | 0.999997914989212 | SCAMP5/CADPS/VSNL1/DYNLL1/NR0B2/ADAM8/APLN/A | 16 | FALSE | FALSE |
| robust_up | BP | GO:0015914 | phospholipid transport | 5/1235 | 69/10880 | 0.90493120090806 | 0.999997914989212 | 0.999997914989212 | PLEKHA8P1/APOA1/SCP2/SERINC5/PCTP | 5 | FALSE | FALSE |
| robust_up | BP | GO:0043112 | receptor metabolic process | 5/1235 | 69/10880 | 0.90493120090806 | 0.999997914989212 | 0.999997914989212 | SORL1/PEX1/PEX12/LGMN/SNCA | 5 | FALSE | FALSE |
| robust_up | BP | GO:0044784 | metaphase/anaphase transition of cell cycle | 5/1235 | 69/10880 | 0.90493120090806 | 0.999997914989212 | 0.999997914989212 | MAD2L1/CDC23/SMARCE1/CCNB1/BRD7 | 5 | FALSE | FALSE |
| robust_up | BP | GO:0046634 | regulation of alpha-beta T cell activation | 5/1235 | 69/10880 | 0.90493120090806 | 0.999997914989212 | 0.999997914989212 | PRDM1/PTPRC/SHB/NKAP/LGALS1 | 5 | FALSE | FALSE |
| robust_up | BP | GO:0031334 | positive regulation of protein-containing complex assem | 14/1235 | 165/10880 | 0.906408520200216 | 0.999997914989212 | 0.999997914989212 | BAX/CRBN/ISG15/ATAT1/SUMO1/SLAIN1/EVL/PAK1/CLU | 14 | FALSE | FALSE |
| robust_up | BP | GO:1901654 | response to ketone | 14/1235 | 165/10880 | 0.906408520200216 | 0.999997914989212 | 0.999997914989212 | ANXA7/CCND1/FECH/PSPH/PTPRC/HNRNPD/BORCS7/H | 14 | FALSE | FALSE |
| robust_up | BP | GO:0051216 | cartilage development | 11/1235 | 134/10880 | 0.906570183672785 | 0.999997914989212 | 0.999997914989212 | EXT1/BBS2/MDK/TGFBI/HAND2/FGFR3/PBXIP1/MEF2C/ | 11 | FALSE | FALSE |
| robust_up | BP | GO:0000271 | polysaccharide biosynthetic process | 3/1235 | 46/10880 | 0.907009113731928 | 0.999997914989212 | 0.999997914989212 | EXT1/PPP1R3C/ACADM | 3 | FALSE | FALSE |
| robust_up | BP | GO:0006334 | nucleosome assembly | 3/1235 | 46/10880 | 0.907009113731928 | 0.999997914989212 | 0.999997914989212 | NAP1L3/NAP1L2/HMGB2 | 3 | FALSE | FALSE |
| robust_up | BP | GO:0035773 | insulin secretion involved in cellular response to glucose | 3/1235 | 46/10880 | 0.907009113731928 | 0.999997914989212 | 0.999997914989212 | VSNL1/DYNLL1/GPR27 | 3 | FALSE | FALSE |
| robust_up | BP | GO:0042130 | negative regulation of T cell proliferation | 3/1235 | 46/10880 | 0.907009113731928 | 0.999997914989212 | 0.999997914989212 | SPN/TSPAN32/GNRH1 | 3 | FALSE | FALSE |
| robust_up | BP | GO:0050854 | regulation of antigen receptor-mediated signaling path | 3/1235 | 46/10880 | 0.907009113731928 | 0.999997914989212 | 0.999997914989212 | THY1/GBP1/PTPRC | 3 | FALSE | FALSE |
| robust_up | BP | GO:0072078 | nephron tubule morphogenesis | 3/1235 | 46/10880 | 0.907009113731928 | 0.999997914989212 | 0.999997914989212 | MAGED1/IRX3/FGF1 | 3 | FALSE | FALSE |
| robust_up | BP | GO:1902116 | negative regulation of organelle assembly | 3/1235 | 46/10880 | 0.907009113731928 | 0.999997914989212 | 0.999997914989212 | LIMK2/KIF24/ODF2L | 3 | FALSE | FALSE |
| robust_up | BP | GO:2000401 | regulation of lymphocyte migration | 3/1235 | 46/10880 | 0.907009113731928 | 0.999997914989212 | 0.999997914989212 | SPN/ADAM8/ITGA4 | 3 | FALSE | FALSE |
| robust_up | BP | GO:0042886 | amide transport | 18/1235 | 206/10880 | 0.907903315417794 | 0.999997914989212 | 0.999997914989212 | PLEKHA8P1/VSNL1/DYNLL1/NR0B2/PFKL/APLN/UQCC2/ | 18 | FALSE | FALSE |
| robust_up | BP | GO:0016925 | protein sumoylation | 4/1235 | 58/10880 | 0.908039548426648 | 0.999997914989212 | 0.999997914989212 | HMG20A/SUMO1/IFIH1/UBE2I | 4 | FALSE | FALSE |
| robust_up | BP | GO:0048708 | astrocyte differentiation | 4/1235 | 58/10880 | 0.908039548426648 | 0.999997914989212 | 0.999997914989212 | GFAP/MFSD8/NR3C1/BIN1 | 4 | FALSE | FALSE |
| robust_up | BP | GO:0051279 | regulation of release of sequestered calcium ion into cyt | 4/1235 | 58/10880 | 0.908039548426648 | 0.999997914989212 | 0.999997914989212 | BAX/THY1/CXCL9/SNCA | 4 | FALSE | FALSE |
| robust_up | BP | GO:1902373 | negative regulation of mRNA catabolic process | 4/1235 | 58/10880 | 0.908039548426648 | 0.999997914989212 | 0.999997914989212 | HNRNPD/RBM10/TRAF2/ANGEL2 | 4 | FALSE | FALSE |
| robust_up | BP | GO:1903578 | regulation of ATP metabolic process | 4/1235 | 58/10880 | 0.908039548426648 | 0.999997914989212 | 0.999997914989212 | UCHL1/DNAJC30/IER3/NDUFC2 | 4 | FALSE | FALSE |
| robust_up | BP | GO:0007266 | Rho protein signal transduction | 10/1235 | 124/10880 | 0.909021920198121 | 0.999997914989212 | 0.999997914989212 | CCDC125/APOA1/ARHGDIG/STMN1/P2RY8/PIN1/ARHGE | 10 | FALSE | FALSE |
| robust_up | BP | GO:0090276 | regulation of peptide hormone secretion | 10/1235 | 124/10880 | 0.909021920198121 | 0.999997914989212 | 0.999997914989212 | VSNL1/DYNLL1/NR0B2/PFKL/APLN/UQCC2/SIRT4/GPR2 | 10 | FALSE | FALSE |
| robust_up | BP | GO:0010721 | negative regulation of cell development | 15/1235 | 176/10880 | 0.90969065768491 | 0.999997914989212 | 0.999997914989212 | SEMA5A/SORL1/THY1/HMGB3/INPP5D/LRRC17/MDK/B2 | 15 | FALSE | FALSE |
| robust_up | BP | GO:0043254 | regulation of protein-containing complex assembly | 32/1235 | 345/10880 | 0.909768401305068 | 0.999997914989212 | 0.999997914989212 | JAM3/BAX/SORL1/BBS10/BRSK1/CRBN/GFAP/ISG15/AT | 32 | FALSE | FALSE |
| robust_up | BP | GO:0042147 | retrograde transport, endosome to Golgi | 7/1235 | 92/10880 | 0.90991425539061 | 0.999997914989212 | 0.999997914989212 | CLTCL1/SORL1/TBC1D17/VPS52/WASH6P/ARL1/STX16 | 7 | FALSE | FALSE |
| robust_up | BP | GO:0050768 | negative regulation of neurogenesis | 7/1235 | 92/10880 | 0.90991425539061 | 0.999997914989212 | 0.999997914989212 | SEMA5A/SORL1/THY1/B2M/EPHA7/PTN/SEMA6C | 7 | FALSE | FALSE |
| robust_up | BP | GO:0006900 | vesicle budding from membrane | 6/1235 | 81/10880 | 0.909994431986058 | 0.999997914989212 | 0.999997914989212 | TRAPPC2/KLHL12/AP3M2/PDCD6/MX2/MX1 | 6 | FALSE | FALSE |
| robust_up | BP | GO:0015749 | monosaccharide transmembrane transport | 6/1235 | 81/10880 | 0.909994431986058 | 0.999997914989212 | 0.999997914989212 | CLTCL1/SLC25A27/SLC2A11/SESN2/SLC50A1/SLC23A2 | 6 | FALSE | FALSE |
| robust_up | BP | GO:0031123 | RNA 3'-end processing | 6/1235 | 81/10880 | 0.909994431986058 | 0.999997914989212 | 0.999997914989212 | ELAC1/REXO5/CSTF3/ANGEL2/CCNB1/INTS9 | 6 | FALSE | FALSE |
| robust_up | BP | GO:0051783 | regulation of nuclear division | 6/1235 | 81/10880 | 0.909994431986058 | 0.999997914989212 | 0.999997914989212 | TOM1L2/MAD2L1/CCDC8/CDC23/PIN1/CCNB1 | 6 | FALSE | FALSE |
| robust_up | BP | GO:0003081 | regulation of systemic arterial blood pressure by renin-a | 1/1235 | 20/10880 | 0.91036154260727 | 0.999997914989212 | 0.999997914989212 | MME | 1 | FALSE | FALSE |
| robust_up | BP | GO:0007042 | lysosomal lumen acidification | 1/1235 | 20/10880 | 0.91036154260727 | 0.999997914989212 | 0.999997914989212 | TMEM9 | 1 | FALSE | FALSE |
| robust_up | BP | GO:0007143 | female meiotic nuclear division | 1/1235 | 20/10880 | 0.91036154260727 | 0.999997914989212 | 0.999997914989212 | SKA2 | 1 | FALSE | FALSE |
| robust_up | BP | GO:0007549 | sex-chromosome dosage compensation | 1/1235 | 20/10880 | 0.91036154260727 | 0.999997914989212 | 0.999997914989212 | HDAC3 | 1 | FALSE | FALSE |
| robust_up | BP | GO:0009048 | dosage compensation by inactivation of X chromosome | 1/1235 | 20/10880 | 0.91036154260727 | 0.999997914989212 | 0.999997914989212 | HDAC3 | 1 | FALSE | FALSE |
| robust_up | BP | GO:0010875 | positive regulation of cholesterol efflux | 1/1235 | 20/10880 | 0.91036154260727 | 0.999997914989212 | 0.999997914989212 | APOA1 | 1 | FALSE | FALSE |
| robust_up | BP | GO:0014047 | glutamate secretion | 1/1235 | 20/10880 | 0.91036154260727 | 0.999997914989212 | 0.999997914989212 | SNCA | 1 | FALSE | FALSE |
| robust_up | BP | GO:0014829 | vascular associated smooth muscle contraction | 1/1235 | 20/10880 | 0.91036154260727 | 0.999997914989212 | 0.999997914989212 | BBS2 | 1 | FALSE | FALSE |
| robust_up | BP | GO:0031145 | anaphase-promoting complex-dependent catabolic proc | 1/1235 | 20/10880 | 0.91036154260727 | 0.999997914989212 | 0.999997914989212 | CDC23 | 1 | FALSE | FALSE |
| robust_up | BP | GO:0032410 | negative regulation of transporter activity | 1/1235 | 20/10880 | 0.91036154260727 | 0.999997914989212 | 0.999997914989212 | SUMO1 | 1 | FALSE | FALSE |
| robust_up | BP | GO:0034367 | protein-containing complex remodeling | 1/1235 | 20/10880 | 0.91036154260727 | 0.999997914989212 | 0.999997914989212 | APOA1 | 1 | FALSE | FALSE |
| robust_up | BP | GO:0035162 | embryonic hemopoiesis | 1/1235 | 20/10880 | 0.91036154260727 | 0.999997914989212 | 0.999997914989212 | KIT | 1 | FALSE | FALSE |
| robust_up | BP | GO:0036092 | phosphatidylinositol-3-phosphate biosynthetic process | 1/1235 | 20/10880 | 0.91036154260727 | 0.999997914989212 | 0.999997914989212 | PIK3C2B | 1 | FALSE | FALSE |
| robust_up | BP | GO:0045722 | positive regulation of gluconeogenesis | 1/1235 | 20/10880 | 0.91036154260727 | 0.999997914989212 | 0.999997914989212 | SIRT7 | 1 | FALSE | FALSE |
| robust_up | BP | GO:0046716 | muscle cell cellular homeostasis | 1/1235 | 20/10880 | 0.91036154260727 | 0.999997914989212 | 0.999997914989212 | SOD1 | 1 | FALSE | FALSE |
| robust_up | BP | GO:0048745 | smooth muscle tissue development | 1/1235 | 20/10880 | 0.91036154260727 | 0.999997914989212 | 0.999997914989212 | EFEMP2 | 1 | FALSE | FALSE |
| robust_up | BP | GO:0050650 | chondroitin sulfate proteoglycan biosynthetic process | 1/1235 | 20/10880 | 0.91036154260727 | 0.999997914989212 | 0.999997914989212 | XYLT2 | 1 | FALSE | FALSE |
| robust_up | BP | GO:0051984 | positive regulation of chromosome segregation | 1/1235 | 20/10880 | 0.91036154260727 | 0.999997914989212 | 0.999997914989212 | CCNB1 | 1 | FALSE | FALSE |
| robust_up | BP | GO:0060307 | regulation of ventricular cardiac muscle cell membrane r | 1/1235 | 20/10880 | 0.91036154260727 | 0.999997914989212 | 0.999997914989212 | NOS1 | 1 | FALSE | FALSE |
| robust_up | BP | GO:0060396 | growth hormone receptor signaling pathway | 1/1235 | 20/10880 | 0.91036154260727 | 0.999997914989212 | 0.999997914989212 | LEPROTL1 | 1 | FALSE | FALSE |
| robust_up | BP | GO:0060444 | branching involved in mammary gland duct morphogene | 1/1235 | 20/10880 | 0.91036154260727 | 0.999997914989212 | 0.999997914989212 | ESR1 | 1 | FALSE | FALSE |
| robust_up | BP | GO:0072010 | glomerular epithelium development | 1/1235 | 20/10880 | 0.91036154260727 | 0.999997914989212 | 0.999997914989212 | EXT1 | 1 | FALSE | FALSE |
| robust_up | BP | GO:0086012 | membrane depolarization during cardiac muscle cell acti | 1/1235 | 20/10880 | 0.91036154260727 | 0.999997914989212 | 0.999997914989212 | SCN2B | 1 | FALSE | FALSE |
| robust_up | BP | GO:0090141 | positive regulation of mitochondrial fission | 1/1235 | 20/10880 | 0.91036154260727 | 0.999997914989212 | 0.999997914989212 | MIEF2 | 1 | FALSE | FALSE |
| robust_up | BP | GO:0097049 | motor neuron apoptotic process | 1/1235 | 20/10880 | 0.91036154260727 | 0.999997914989212 | 0.999997914989212 | BAX | 1 | FALSE | FALSE |
| robust_up | BP | GO:0099171 | presynaptic modulation of chemical synaptic transmissi | 1/1235 | 20/10880 | 0.91036154260727 | 0.999997914989212 | 0.999997914989212 | CHRM2 | 1 | FALSE | FALSE |
| robust_up | BP | GO:0110110 | positive regulation of animal organ morphogenesis | 1/1235 | 20/10880 | 0.91036154260727 | 0.999997914989212 | 0.999997914989212 | FGF1 | 1 | FALSE | FALSE |
| robust_up | BP | GO:1901223 | negative regulation of non-canonical NF-kappaB signal t | 1/1235 | 20/10880 | 0.91036154260727 | 0.999997914989212 | 0.999997914989212 | NDUFC2 | 1 | FALSE | FALSE |
| robust_up | BP | GO:1903579 | negative regulation of ATP metabolic process | 1/1235 | 20/10880 | 0.91036154260727 | 0.999997914989212 | 0.999997914989212 | IER3 | 1 | FALSE | FALSE |

| set | ONTOLOGY | ID | Description | GeneRatio | BgRatio | pvalue | p.adjust | qvalue | geneID | Count | contains_NPPA | contains_NPPB |
|---|---|---|---|---|---|---|---|---|---|---|---|---|
| robust_up | BP | GO:2000316 | regulation of T-helper 17 type immune response | 1/1235 | 20/10880 | 0.91036154260727 | 0.999997914989212 | 0.999997914989212 | LGALS1 | 1 | FALSE | FALSE |
| robust_up | BP | GO:0051592 | response to calcium ion | 8/1235 | 103/10880 | 0.910703011496588 | 0.999997914989212 | 0.999997914989212 | ANXA7/CCND1/MNAT1/HNRNPD/PDCD6/PENK/MEF2C/ | 8 | FALSE | FALSE |
| robust_up | BP | GO:0001658 | branching involved in ureteric bud morphogenesis | 2/1235 | 34/10880 | 0.91131042494409 | 0.999997914989212 | 0.999997914989212 | MAGED1/FGF1 | 2 | FALSE | FALSE |
| robust_up | BP | GO:0007622 | rhythmic behavior | 2/1235 | 34/10880 | 0.91131042494409 | 0.999997914989212 | 0.999997914989212 | PTGDS/MTA1 | 2 | FALSE | FALSE |
| robust_up | BP | GO:0010043 | response to zinc ion | 2/1235 | 34/10880 | 0.91131042494409 | 0.999997914989212 | 0.999997914989212 | SLC30A1/DDX19A | 2 | FALSE | FALSE |
| robust_up | BP | GO:0016180 | snRNA processing | 2/1235 | 34/10880 | 0.91131042494409 | 0.999997914989212 | 0.999997914989212 | INTS3/INTS9 | 2 | FALSE | FALSE |
| robust_up | BP | GO:0034389 | lipid droplet organization | 2/1235 | 34/10880 | 0.91131042494409 | 0.999997914989212 | 0.999997914989212 | PTGFRN/CHKA | 2 | FALSE | FALSE |
| robust_up | BP | GO:0045682 | regulation of epidermis development | 2/1235 | 34/10880 | 0.91131042494409 | 0.999997914989212 | 0.999997914989212 | SFRP4/TMEM79 | 2 | FALSE | FALSE |
| robust_up | BP | GO:0045773 | positive regulation of axon extension | 2/1235 | 34/10880 | 0.91131042494409 | 0.999997914989212 | 0.999997914989212 | SEMA5A/PAK1 | 2 | FALSE | FALSE |
| robust_up | BP | GO:0046638 | positive regulation of alpha-beta T cell differentiation | 2/1235 | 34/10880 | 0.91131042494409 | 0.999997914989212 | 0.999997914989212 | SHB/NKAP | 2 | FALSE | FALSE |
| robust_up | BP | GO:0090329 | regulation of DNA-templated DNA replication | 2/1235 | 34/10880 | 0.91131042494409 | 0.999997914989212 | 0.999997914989212 | DYNLL1/MCM6 | 2 | FALSE | FALSE |
| robust_up | BP | GO:0043583 | ear development | 11/1235 | 135/10880 | 0.911324284237262 | 0.999997914989212 | 0.999997914989212 | SLC25A27/TTC8/HPN/BLOC1S5/MKS1/SOD1/FZD2/SLITR | 11 | FALSE | FALSE |
| robust_up | BP | GO:0045055 | regulated exocytosis | 11/1235 | 135/10880 | 0.911324284237262 | 0.999997914989212 | 0.999997914989212 | SCAMP5/CADPS/BRSK1/SNPH/EFR3A/PTGDS/TMEM79/[illegible] | 11 | FALSE | FALSE |
| robust_up | BP | GO:0097529 | myeloid leukocyte migration | 11/1235 | 135/10880 | 0.911324284237262 | 0.999997914989212 | 0.999997914989212 | JAM3/JAML/IL34/CXCL9/ADAM8/C1QBP/MDK/VEGFC/K | 11 | FALSE | FALSE |
| robust_up | BP | GO:0019217 | regulation of fatty acid metabolic process | 5/1235 | 70/10880 | 0.911386839210155 | 0.999997914989212 | 0.999997914989212 | TYSND1/FMO4/SIRT4/SNCA/CD74 | 5 | FALSE | FALSE |
| robust_up | BP | GO:0043547 | positive regulation of GTPase activity | 5/1235 | 70/10880 | 0.911386839210155 | 0.999997914989212 | 0.999997914989212 | CCDC125/THY1/PIP5K1A/AGRN/DOCK10 | 5 | FALSE | FALSE |
| robust_up | BP | GO:0070534 | protein K63-linked ubiquitination | 5/1235 | 70/10880 | 0.911386839210155 | 0.999997914989212 | 0.999997914989212 | TRIM22/SESN2/TRAF2/PARP10/SKP2 | 5 | FALSE | FALSE |
| robust_up | BP | GO:0033002 | muscle cell proliferation | 13/1235 | 156/10880 | 0.912090770395343 | 0.999997914989212 | 0.999997914989212 | MYOCD/MNAT1/APLN/TENM4/PAK1/RBM10/EFEMP2/[illegible] | 13 | FALSE | FALSE |
| robust_up | BP | GO:0051651 | maintenance of location in cell | 13/1235 | 156/10880 | 0.912090770395343 | 0.999997914989212 | 0.999997914989212 | BAX/SORL1/THY1/CXCL9/PTPRC/GHITM/HDAC3/SPOUT | 13 | FALSE | FALSE |
| robust_up | BP | GO:0048732 | gland development | 27/1235 | 297/10880 | 0.912861215406933 | 0.999997914989212 | 0.999997914989212 | BAX/EXT1/APOA1/CCND1/PPDPF/HPN/ACADM/RHBDD3 | 27 | FALSE | FALSE |
| robust_up | BP | GO:0030323 | respiratory tube development | 12/1235 | 146/10880 | 0.913780304469271 | 0.999997914989212 | 0.999997914989212 | MYOCD/EXT1/MME/CCDC40/ATXN1/CLCN2/HSD11B1/F | 12 | FALSE | FALSE |
| robust_up | BP | GO:0015833 | peptide transport | 15/1235 | 177/10880 | 0.913787489044759 | 0.999997914989212 | 0.999997914989212 | VSNL1/DYNLL1/NR0B2/PFKL/APLN/UQCC2/SIRT4/GPR2 | 15 | FALSE | FALSE |
| robust_up | BP | GO:0006665 | sphingolipid metabolic process | 10/1235 | 125/10880 | 0.913842738804551 | 0.999997914989212 | 0.999997914989212 | BAX/B4GALNT1/TECRL/ABCG2/B3GALNT1/CASP1/HACD | 10 | FALSE | FALSE |
| robust_up | BP | GO:0010976 | positive regulation of neuron projection development | 10/1235 | 125/10880 | 0.913842738804551 | 0.999997914989212 | 0.999997914989212 | RGS2/CAMK2B/SERPINI1/FZD1/MAPRE3/SLC30A1/MDK | 10 | FALSE | FALSE |
| robust_up | BP | GO:0002534 | cytokine production involved in inflammatory response | 3/1235 | 47/10880 | 0.914545734971461 | 0.999997914989212 | 0.999997914989212 | CHID1/CUEDC2/ADCY7 | 3 | FALSE | FALSE |
| robust_up | BP | GO:0048332 | mesoderm morphogenesis | 3/1235 | 47/10880 | 0.914545734971461 | 0.999997914989212 | 0.999997914989212 | WLS/INHBA/ITGA2 | 3 | FALSE | FALSE |
| robust_up | BP | GO:0072088 | nephron epithelium morphogenesis | 3/1235 | 47/10880 | 0.914545734971461 | 0.999997914989212 | 0.999997914989212 | MAGED1/IRX3/FGF1 | 3 | FALSE | FALSE |
| robust_up | BP | GO:0072678 | T cell migration | 3/1235 | 47/10880 | 0.914545734971461 | 0.999997914989212 | 0.999997914989212 | SPN/ADAM8/ITGA4 | 3 | FALSE | FALSE |
| robust_up | BP | GO:1900015 | regulation of cytokine production involved in inflammat | 3/1235 | 47/10880 | 0.914545734971461 | 0.999997914989212 | 0.999997914989212 | CHID1/CUEDC2/ADCY7 | 3 | FALSE | FALSE |
| robust_up | BP | GO:0001892 | embryonic placenta development | 4/1235 | 59/10880 | 0.914813483078851 | 0.999997914989212 | 0.999997914989212 | PRDM1/CASP8/PCDH12/TFEB | 4 | FALSE | FALSE |
| robust_up | BP | GO:0002224 | toll-like receptor signaling pathway | 4/1235 | 59/10880 | 0.914813483078851 | 0.999997914989212 | 0.999997914989212 | ESR1/IRF7/SARM1/LRRC14 | 4 | FALSE | FALSE |
| robust_up | BP | GO:0006903 | vesicle targeting | 4/1235 | 59/10880 | 0.914813483078851 | 0.999997914989212 | 0.999997914989212 | TRAPPC2/KLHL12/PDCD6/CEP19 | 4 | FALSE | FALSE |
| robust_up | BP | GO:0032609 | type II interferon production | 4/1235 | 59/10880 | 0.914813483078851 | 0.999997914989212 | 0.999997914989212 | ISG15/C1QBP/BTN3A1/INHBA | 4 | FALSE | FALSE |
| robust_up | BP | GO:0032649 | regulation of type II interferon production | 4/1235 | 59/10880 | 0.914813483078851 | 0.999997914989212 | 0.999997914989212 | ISG15/C1QBP/BTN3A1/INHBA | 4 | FALSE | FALSE |
| robust_up | BP | GO:0045185 | maintenance of protein location | 4/1235 | 59/10880 | 0.914813483078851 | 0.999997914989212 | 0.999997914989212 | SORL1/HDAC3/DAND5/CHCHD10 | 4 | FALSE | FALSE |
| robust_up | BP | GO:0072080 | nephron tubule development | 4/1235 | 59/10880 | 0.914813483078851 | 0.999997914989212 | 0.999997914989212 | MAGED1/IRX3/FGF1/MEF2C | 4 | FALSE | FALSE |
| robust_up | BP | GO:0010959 | regulation of metal ion transport | 20/1235 | 228/10880 | 0.914897852612097 | 0.999997914989212 | 0.999997914989212 | SCN2B/BAX/CAMK2B/NPPA/THY1/CXCL9/EPB41/SUMO1 | 20 | TRUE | FALSE |
| robust_up | BP | GO:0019058 | viral life cycle | 20/1235 | 228/10880 | 0.914897852612097 | 0.999997914989212 | 0.999997914989212 | PCBP2/BICD1/TNFRSF4/PPIE/ISG15/OAS3/SPCS1/OAS1/[illegible] | 20 | FALSE | FALSE |
| robust_up | BP | GO:0050803 | regulation of synapse structure or activity | 20/1235 | 228/10880 | 0.914897852612097 | 0.999997914989212 | 0.999997914989212 | CAMK2B/COLQ/LIN7B/IL1RAP/PLXNC1/FZD1/MAPRE3/K | 20 | FALSE | FALSE |
| robust_up | BP | GO:0060537 | muscle tissue development | 31/1235 | 337/10880 | 0.915079381599192 | 0.999997914989212 | 0.999997914989212 | HDAC9/GPCPD1/MYOCD/RGS2/NPPA/FHOD3/MYL2/TN[illegible] | 31 | TRUE | FALSE |
| robust_up | BP | GO:0032984 | protein-containing complex disassembly | 19/1235 | 218/10880 | 0.91513602009428 | 0.999997914989212 | 0.999997914989212 | SEMA5A/GFM2/GABARAPL2/PEX12/KIF24/STMN1/MID1 | 19 | FALSE | FALSE |
| robust_up | BP | GO:0001824 | blastocyst development | 7/1235 | 93/10880 | 0.915372979601159 | 0.999997914989212 | 0.999997914989212 | TTLL1/SF3B6/ARHGDIG/NLE1/CNOT3/NECAB1/LPAR6 | 7 | FALSE | FALSE |
| robust_up | BP | GO:0090092 | regulation of transmembrane receptor protein serine/th | 18/1235 | 208/10880 | 0.915516284042712 | 0.999997914989212 | 0.999997914989212 | MYOCD/SORL1/PMEPA1/SFRP4/FZD1/RASL11B/ASPN/A | 18 | FALSE | FALSE |
| robust_up | BP | GO:0006096 | glycolytic process | 6/1235 | 82/10880 | 0.915761505780659 | 0.999997914989212 | 0.999997914989212 | XPO4/PFKL/GAPDH/UCHL1/IER3/MFSD8 | 6 | FALSE | FALSE |
| robust_up | BP | GO:0035710 | CD4-positive, alpha-beta T cell activation | 6/1235 | 82/10880 | 0.915761505780659 | 0.999997914989212 | 0.999997914989212 | SPN/STAT4/SHB/MEN1/RSAD2/LGALS1 | 6 | FALSE | FALSE |
| robust_up | BP | GO:0071674 | mononuclear cell migration | 11/1235 | 136/10880 | 0.915873832379871 | 0.999997914989212 | 0.999997914989212 | JAM3/JAML/EXT1/IL34/SPN/ADAM8/ITGA4/C1QBP/MD | 11 | FALSE | FALSE |
| robust_up | BP | GO:0072594 | establishment of protein localization to organelle | 38/1235 | 406/10880 | 0.917419834005696 | 0.999997914989212 | 0.999997914989212 | BAX/MDFIC/SORL1/PEX19/RANBP17/SEC61A2/NAGPA/ | 38 | FALSE | FALSE |
| robust_up | BP | GO:0019319 | hexose biosynthetic process | 5/1235 | 71/10880 | 0.9174546650804 | 0.999997914989212 | 0.999997914989212 | ACADM/SLC25A11/SIRT7/SESN2/NR3C1 | 5 | FALSE | FALSE |
| robust_up | BP | GO:0042303 | molting cycle | 5/1235 | 71/10880 | 0.9174546650804 | 0.999997914989212 | 0.999997914989212 | EXT1/TRPV3/TMEM79/INHBA/GORAB | 5 | FALSE | FALSE |
| robust_up | BP | GO:0042633 | hair cycle | 5/1235 | 71/10880 | 0.9174546650804 | 0.999997914989212 | 0.999997914989212 | EXT1/TRPV3/TMEM79/INHBA/GORAB | 5 | FALSE | FALSE |
| robust_up | BP | GO:0050764 | regulation of phagocytosis | 5/1235 | 71/10880 | 0.9174546650804 | 0.999997914989212 | 0.999997914989212 | APOA1/PTPRC/LYAR/SOD1/ITGA2 | 5 | FALSE | FALSE |
| robust_up | BP | GO:0007159 | leukocyte cell-cell adhesion | 24/1235 | 269/10880 | 0.918282459141027 | 0.999997914989212 | 0.999997914989212 | SELL/PODXL2/EXT1/THY1/SPN/CERCAM/ADAM8/ITGA4 | 24 | FALSE | FALSE |
| robust_up | BP | GO:0009124 | nucleoside monophosphate biosynthetic process | 2/1235 | 35/10880 | 0.919521451824014 | 0.999997914989212 | 0.999997914989212 | HPRT1/DHODH | 2 | FALSE | FALSE |
| robust_up | BP | GO:0021762 | substantia nigra development | 2/1235 | 35/10880 | 0.919521451824014 | 0.999997914989212 | 0.999997914989212 | DYNLL1/S100A1 | 2 | FALSE | FALSE |
| robust_up | BP | GO:0033047 | regulation of mitotic sister chromatid segregation | 2/1235 | 35/10880 | 0.919521451824014 | 0.999997914989212 | 0.999997914989212 | MAD2L1/CCNB1 | 2 | FALSE | FALSE |
| robust_up | BP | GO:0033628 | regulation of cell adhesion mediated by integrin | 2/1235 | 35/10880 | 0.919521451824014 | 0.999997914989212 | 0.999997914989212 | JAM3/CIB1 | 2 | FALSE | FALSE |
| robust_up | BP | GO:0043370 | regulation of CD4-positive, alpha-beta T cell differentiati | 2/1235 | 35/10880 | 0.919521451824014 | 0.999997914989212 | 0.999997914989212 | SHB/LGALS1 | 2 | FALSE | FALSE |
| robust_up | BP | GO:0043616 | keratinocyte proliferation | 2/1235 | 35/10880 | 0.919521451824014 | 0.999997914989212 | 0.999997914989212 | MDK/IFT80 | 2 | FALSE | FALSE |
| robust_up | BP | GO:0150117 | positive regulation of cell-substrate junction organizatio | 2/1235 | 35/10880 | 0.919521451824014 | 0.999997914989212 | 0.999997914989212 | THY1/COL16A1 | 2 | FALSE | FALSE |
| robust_up | BP | GO:1905037 | autophagosome organization | 11/1235 | 137/10880 | 0.920225017663941 | 0.999997914989212 | 0.999997914989212 | GABARAPL2/TP53INP1/ATG4C/RBX1/PIK3C2B/CASP8/NS | 11 | FALSE | FALSE |
| robust_up | BP | GO:0002790 | peptide secretion | 13/1235 | 158/10880 | 0.9203899612721 | 0.999997914989212 | 0.999997914989212 | VSNL1/DYNLL1/NR0B2/PFKL/APLN/UQCC2/SIRT4/GPR2 | 13 | FALSE | FALSE |
| robust_up | BP | GO:0034765 | regulation of monoatomic ion transmembrane transport | 16/1235 | 189/10880 | 0.920518676946452 | 0.999997914989212 | 0.999997914989212 | BAX/NPPA/THY1/CRBN/CXCL9/SUMO1/NOS1/RGS4/SLC | 16 | TRUE | FALSE |

| set | ONTOLOGY | ID | Description | GeneRatio | BgRatio | pvalue | p.adjust | qvalue | geneID | Count | contains_NPPA | contains_NPPB |
| --- | --- | --- | --- | --- | --- | --- | --- | --- | --- | --- | --- | --- |
| robust_up | BP | GO:0010592 | positive regulation of lamellipodium assembly | 1/1235 | 21/10880 | 0.920555234585172 | 0.999997914989212 | 0.999997914989212 | FSCN1 | 1 | FALSE | FALSE |
| robust_up | BP | GO:0021884 | forebrain neuron development | 1/1235 | 21/10880 | 0.920555234585172 | 0.999997914989212 | 0.999997914989212 | UQCRQ | 1 | FALSE | FALSE |
| robust_up | BP | GO:0030261 | chromosome condensation | 1/1235 | 21/10880 | 0.920555234585172 | 0.999997914989212 | 0.999997914989212 | CCNB1 | 1 | FALSE | FALSE |
| robust_up | BP | GO:0031338 | regulation of vesicle fusion | 1/1235 | 21/10880 | 0.920555234585172 | 0.999997914989212 | 0.999997914989212 | SNCA | 1 | FALSE | FALSE |
| robust_up | BP | GO:0031664 | regulation of lipopolysaccharide-mediated signaling pat | 1/1235 | 21/10880 | 0.920555234585172 | 0.999997914989212 | 0.999997914989212 | CARD8 | 1 | FALSE | FALSE |
| robust_up | BP | GO:0032369 | negative regulation of lipid transport | 1/1235 | 21/10880 | 0.920555234585172 | 0.999997914989212 | 0.999997914989212 | CRY2 | 1 | FALSE | FALSE |
| robust_up | BP | GO:0034244 | negative regulation of transcription elongation by RNA p | 1/1235 | 21/10880 | 0.920555234585172 | 0.999997914989212 | 0.999997914989212 | RECQL5 | 1 | FALSE | FALSE |
| robust_up | BP | GO:0034383 | low-density lipoprotein particle clearance | 1/1235 | 21/10880 | 0.920555234585172 | 0.999997914989212 | 0.999997914989212 | CNPY2 | 1 | FALSE | FALSE |
| robust_up | BP | GO:0034616 | response to laminar fluid shear stress | 1/1235 | 21/10880 | 0.920555234585172 | 0.999997914989212 | 0.999997914989212 | PRKACB | 1 | FALSE | FALSE |
| robust_up | BP | GO:0043372 | positive regulation of CD4-positive, alpha-beta T cell diff | 1/1235 | 21/10880 | 0.920555234585172 | 0.999997914989212 | 0.999997914989212 | SHB | 1 | FALSE | FALSE |
| robust_up | BP | GO:0044804 | nucleophagy | 1/1235 | 21/10880 | 0.920555234585172 | 0.999997914989212 | 0.999997914989212 | ATG4C | 1 | FALSE | FALSE |
| robust_up | BP | GO:0045980 | negative regulation of nucleotide metabolic process | 1/1235 | 21/10880 | 0.920555234585172 | 0.999997914989212 | 0.999997914989212 | IER3 | 1 | FALSE | FALSE |
| robust_up | BP | GO:0046039 | GTP metabolic process | 1/1235 | 21/10880 | 0.920555234585172 | 0.999997914989212 | 0.999997914989212 | NME5 | 1 | FALSE | FALSE |
| robust_up | BP | GO:0046856 | phosphatidylinositol dephosphorylation | 1/1235 | 21/10880 | 0.920555234585172 | 0.999997914989212 | 0.999997914989212 | INPP5D | 1 | FALSE | FALSE |
| robust_up | BP | GO:0050432 | catecholamine secretion | 1/1235 | 21/10880 | 0.920555234585172 | 0.999997914989212 | 0.999997914989212 | SNCA | 1 | FALSE | FALSE |
| robust_up | BP | GO:0050820 | positive regulation of coagulation | 1/1235 | 21/10880 | 0.920555234585172 | 0.999997914989212 | 0.999997914989212 | F3 | 1 | FALSE | FALSE |
| robust_up | BP | GO:0061620 | glycolytic process through glucose-6-phosphate | 1/1235 | 21/10880 | 0.920555234585172 | 0.999997914989212 | 0.999997914989212 | PFKL | 1 | FALSE | FALSE |
| robust_up | BP | GO:0070168 | negative regulation of biomineral tissue development | 1/1235 | 21/10880 | 0.920555234585172 | 0.999997914989212 | 0.999997914989212 | ASPN | 1 | FALSE | FALSE |
| robust_up | BP | GO:0071218 | cellular response to misfolded protein | 1/1235 | 21/10880 | 0.920555234585172 | 0.999997914989212 | 0.999997914989212 | AKIRIN2 | 1 | FALSE | FALSE |
| robust_up | BP | GO:0071378 | cellular response to growth hormone stimulus | 1/1235 | 21/10880 | 0.920555234585172 | 0.999997914989212 | 0.999997914989212 | LEPROTL1 | 1 | FALSE | FALSE |
| robust_up | BP | GO:0090128 | regulation of synapse maturation | 1/1235 | 21/10880 | 0.920555234585172 | 0.999997914989212 | 0.999997914989212 | CAMK2B | 1 | FALSE | FALSE |
| robust_up | BP | GO:0097484 | dendrite extension | 1/1235 | 21/10880 | 0.920555234585172 | 0.999997914989212 | 0.999997914989212 | SLC23A2 | 1 | FALSE | FALSE |
| robust_up | BP | GO:0150105 | protein localization to cell-cell junction | 1/1235 | 21/10880 | 0.920555234585172 | 0.999997914989212 | 0.999997914989212 | CGNL1 | 1 | FALSE | FALSE |
| robust_up | BP | GO:1900543 | negative regulation of purine nucleotide metabolic proc | 1/1235 | 21/10880 | 0.920555234585172 | 0.999997914989212 | 0.999997914989212 | IER3 | 1 | FALSE | FALSE |
| robust_up | BP | GO:1901673 | regulation of mitotic spindle assembly | 1/1235 | 21/10880 | 0.920555234585172 | 0.999997914989212 | 0.999997914989212 | CCSAP | 1 | FALSE | FALSE |
| robust_up | BP | GO:1902993 | positive regulation of amyloid precursor protein cataboli | 1/1235 | 21/10880 | 0.920555234585172 | 0.999997914989212 | 0.999997914989212 | CLU | 1 | FALSE | FALSE |
| robust_up | BP | GO:1990806 | ligand-gated ion channel signaling pathway | 1/1235 | 21/10880 | 0.920555234585172 | 0.999997914989212 | 0.999997914989212 | MEF2C | 1 | FALSE | FALSE |
| robust_up | BP | GO:0001101 | response to acid chemical | 8/1235 | 105/10880 | 0.92076212999998 | 0.999997914989212 | 0.999997914989212 | COL16A1/HNRNPD/SESN2/COL4A6/PRMT1/RBX1/CPEB | 8 | FALSE | FALSE |
| robust_up | BP | GO:0006090 | pyruvate metabolic process | 8/1235 | 105/10880 | 0.92076212999998 | 0.999997914989212 | 0.999997914989212 | XPO4/PFKL/GAPDH/DLD/UCHL1/IER3/SIRT4/MFSD8 | 8 | FALSE | FALSE |
| robust_up | BP | GO:0032272 | negative regulation of protein polymerization | 4/1235 | 60/10880 | 0.921138419983222 | 0.999997914989212 | 0.999997914989212 | STMN1/EML2/SSH3/SNCA | 4 | FALSE | FALSE |
| robust_up | BP | GO:0051781 | positive regulation of cell division | 4/1235 | 60/10880 | 0.921138419983222 | 0.999997914989212 | 0.999997914989212 | MDK/FGF1/VEGFC/PTN | 4 | FALSE | FALSE |
| robust_up | BP | GO:0060993 | kidney morphogenesis | 4/1235 | 60/10880 | 0.921138419983222 | 0.999997914989212 | 0.999997914989212 | MAGED1/IRX3/FGF1/NPHP3 | 4 | FALSE | FALSE |
| robust_up | BP | GO:0070664 | negative regulation of leukocyte proliferation | 4/1235 | 60/10880 | 0.921138419983222 | 0.999997914989212 | 0.999997914989212 | SPN/INPP5D/TSPAN32/GNRH1 | 4 | FALSE | FALSE |
| robust_up | BP | GO:1900076 | regulation of cellular response to insulin stimulus | 4/1235 | 60/10880 | 0.921138419983222 | 0.999997914989212 | 0.999997914989212 | SORL1/PAK1/RBX1/PIP4K2B | 4 | FALSE | FALSE |
| robust_up | BP | GO:1904377 | positive regulation of protein localization to cell periphe | 4/1235 | 60/10880 | 0.921138419983222 | 0.999997914989212 | 0.999997914989212 | EPB41/CNPY4/CIB1/SNCA | 4 | FALSE | FALSE |
| robust_up | BP | GO:0006029 | proteoglycan metabolic process | 6/1235 | 83/10880 | 0.921204048759426 | 0.999997914989212 | 0.999997914989212 | EXT1/CHST10/GAL3ST3/EXTL1/SGSH/XYLT2 | 6 | FALSE | FALSE |
| robust_up | BP | GO:0048041 | focal adhesion assembly | 6/1235 | 83/10880 | 0.921204048759426 | 0.999997914989212 | 0.999997914989212 | THY1/COL16A1/PIP5K1A/PHLDB2/ITGA2/LIMCH1 | 6 | FALSE | FALSE |
| robust_up | BP | GO:1900182 | positive regulation of protein localization to nucleus | 6/1235 | 83/10880 | 0.921204048759426 | 0.999997914989212 | 0.999997914989212 | LIMK2/PARP9/SESN2/HDAC3/CDK5RAP3/DMAP1 | 6 | FALSE | FALSE |
| robust_up | BP | GO:0051222 | positive regulation of protein transport | 15/1235 | 179/10880 | 0.921519502759668 | 0.999997914989212 | 0.999997914989212 | SORL1/VSNL1/DYNLL1/NR0B2/ADAM8/XPO4/OAZ2/HD | 15 | FALSE | FALSE |
| robust_up | BP | GO:1905818 | regulation of chromosome separation | 3/1235 | 48/10880 | 0.921522109063948 | 0.999997914989212 | 0.999997914989212 | MAD2L1/CDC23/CCNB1 | 3 | FALSE | FALSE |
| robust_up | BP | GO:0000956 | nuclear-transcribed mRNA catabolic process | 9/1235 | 116/10880 | 0.921588321104179 | 0.999997914989212 | 0.999997914989212 | LSM7/HNRNPD/AGO1/CNOT3/LSM4/SMG9/POLR2G/CP | 9 | FALSE | FALSE |
| robust_up | BP | GO:0050684 | regulation of mRNA processing | 9/1235 | 116/10880 | 0.921588321104179 | 0.999997914989212 | 0.999997914989212 | C1QBP/RBM10/SRPK3/KHDRBS1/SRRM4/PTCD2/CCNB1 | 9 | FALSE | FALSE |
| robust_up | BP | GO:1903052 | positive regulation of proteolysis involved in protein cat | 9/1235 | 116/10880 | 0.921588321104179 | 0.999997914989212 | 0.999997914989212 | SUMO1/RCHY1/OSBPL7/CLU/PSMD10/CDK5RAP3/RBX1 | 9 | FALSE | FALSE |
| robust_up | BP | GO:0002768 | immune response-regulating cell surface receptor signa | 20/1235 | 230/10880 | 0.921741149670739 | 0.999997914989212 | 0.999997914989212 | BAX/THY1/KLHL6/GBP1/INPP5D/FYB1/PTPRC/OAS1/MA | 20 | FALSE | FALSE |
| robust_up | BP | GO:0019216 | regulation of lipid metabolic process | 20/1235 | 230/10880 | 0.921741149670739 | 0.999997914989212 | 0.999997914989212 | SORL1/APOA1/TYSND1/EDF1/FMO4/C1QTNF2/CLCN2/F | 20 | FALSE | FALSE |
| robust_up | BP | GO:0000819 | sister chromatid segregation | 14/1235 | 169/10880 | 0.922762998671068 | 0.999997914989212 | 0.999997914989212 | MZT1/SKA2/EML4/MAD2L1/KIF22/CDC23/WRAP73/CEP | 14 | FALSE | FALSE |
| robust_up | BP | GO:0045766 | positive regulation of angiogenesis | 10/1235 | 127/10880 | 0.922838446349723 | 0.999997914989212 | 0.999997914989212 | SEMA5A/HSPB1/SMOC2/ITGAX/PDCD6/MDK/F3/S100A1 | 10 | FALSE | FALSE |
| robust_up | BP | GO:0034109 | homotypic cell-cell adhesion | 5/1235 | 72/10880 | 0.923153043828881 | 0.999997914989212 | 0.999997914989212 | TSPAN9/HSPB1/TSPAN32/BLOC1S4/FIBP | 5 | FALSE | FALSE |
| robust_up | BP | GO:0035270 | endocrine system development | 5/1235 | 72/10880 | 0.923153043828881 | 0.999997914989212 | 0.999997914989212 | APOA1/MDK/BAK1/NR3C1/SRD5A1 | 5 | FALSE | FALSE |
| robust_up | BP | GO:0086003 | cardiac muscle cell contraction | 5/1235 | 72/10880 | 0.923153043828881 | 0.999997914989212 | 0.999997914989212 | SCN2B/SUMO1/NOS1/KCNJ3/BIN1 | 5 | FALSE | FALSE |
| robust_up | BP | GO:0090316 | positive regulation of intracellular protein transport | 5/1235 | 72/10880 | 0.923153043828881 | 0.999997914989212 | 0.999997914989212 | SORL1/XPO4/OAZ2/HDAC3/DMAP1 | 5 | FALSE | FALSE |
| robust_up | BP | GO:0140238 | presynaptic endocytosis | 5/1235 | 72/10880 | 0.923153043828881 | 0.999997914989212 | 0.999997914989212 | AP3M2/MX2/MX1/SNCA/BIN1 | 5 | FALSE | FALSE |
| robust_up | BP | GO:1902369 | negative regulation of RNA catabolic process | 5/1235 | 72/10880 | 0.923153043828881 | 0.999997914989212 | 0.999997914989212 | ZCCHC17/HNRNPD/RBM10/TRAF2/ANGEL2 | 5 | FALSE | FALSE |
| robust_up | BP | GO:0099504 | synaptic vesicle cycle | 13/1235 | 159/10880 | 0.924286300090449 | 0.999997914989212 | 0.999997914989212 | CADPS/BRSK1/SNPH/EFR3A/AP3M2/MX2/MX1/BSN/PCD | 13 | FALSE | FALSE |
| robust_up | BP | GO:0032006 | regulation of TOR signaling | 11/1235 | 138/10880 | 0.924384029672136 | 0.999997914989212 | 0.999997914989212 | PRKACB/PDCD6/F3/SESN2/HDAC3/PRMT1/RBX1/USP4/ | 11 | FALSE | FALSE |
| robust_up | BP | GO:0003002 | regionalization | 21/1235 | 241/10880 | 0.924698499383639 | 0.999997914989212 | 0.999997914989212 | EXT1/DPCD/DYNC2LI1/CCDC40/NLE1/MKS1/IRX3/FGF1 | 21 | FALSE | FALSE |
| robust_up | BP | GO:0009101 | glycoprotein biosynthetic process | 19/1235 | 221/10880 | 0.925402498513325 | 0.999997914989212 | 0.999997914989212 | EXT1/DPM1/OST4/EOGT/NECAB3/CHST10/GAL3ST3/TU | 19 | FALSE | FALSE |
| robust_up | BP | GO:0001936 | regulation of endothelial cell proliferation | 8/1235 | 106/10880 | 0.925415064288304 | 0.999997914989212 | 0.999997914989212 | SEMA5A/ITGA4/APLN/PDCD6/MDK/F3/MEF2C/HMGB2 | 8 | FALSE | FALSE |
| robust_up | BP | GO:0006493 | protein O-linked glycosylation | 8/1235 | 106/10880 | 0.925415064288304 | 0.999997914989212 | 0.999997914989212 | EXT1/DPM1/EOGT/EXTL1/B3GALNT1/TRAK1/DPM3/XYL | 8 | FALSE | FALSE |
| robust_up | BP | GO:0043534 | blood vessel endothelial cell migration | 8/1235 | 106/10880 | 0.925415064288304 | 0.999997914989212 | 0.999997914989212 | HDAC9/HSPB1/APOA1/GADD45A/VEGFC/CIB1/MEF2C/P | 8 | FALSE | FALSE |
| robust_up | BP | GO:0010565 | regulation of ketone metabolic process | 7/1235 | 95/10880 | 0.925438499194388 | 0.999997914989212 | 0.999997914989212 | TYSND1/FMO4/CLCN2/SIRT4/SIRT5/SNCA/CD74 | 7 | FALSE | FALSE |
| robust_up | BP | GO:0021987 | cerebral cortex development | 7/1235 | 95/10880 | 0.925438499194388 | 0.999997914989212 | 0.999997914989212 | BAX/BBS2/CCDC141/MDK/AKIRIN2/SRD5A1/MBOAT7 | 7 | FALSE | FALSE |

| set | ONTOLOGY | ID | Description | GeneRatio | BgRatio | pvalue | p.adjust | qvalue | geneID | Count | contains_NPPA | contains_NPPB |
|---|---|---|---|---|---|---|---|---|---|---|---|---|
| robust_up | BP | GO:0046631 | alpha-beta T cell activation | 9/1235 | 117/10880 | 0.926004602618338 | 0.999997914989212 | 0.999997914989212 | SPN/STAT4/PRDM1/PTPRC/SHB/MEN1/RSAD2/NKAP/LG | 9 | FALSE | FALSE |
| robust_up | BP | GO:0060348 | bone development | 12/1235 | 149/10880 | 0.926133469711742 | 0.999997914989212 | 0.999997914989212 | EXT1/LRRC17/PTPRC/SFRP4/FGFR3/MEF2C/CYP26B1/IT | 12 | FALSE | FALSE |
| robust_up | BP | GO:0030278 | regulation of ossification | 6/1235 | 84/10880 | 0.926336246985582 | 0.999997914989212 | 0.999997914989212 | ISG15/ATRAID/MDK/ACVR2A/PTN/MEF2C | 6 | FALSE | FALSE |
| robust_up | BP | GO:0090398 | cellular senescence | 6/1235 | 84/10880 | 0.926336246985582 | 0.999997914989212 | 0.999997914989212 | FBXO4/MAPK10/B2M/ZKSCAN3/PLK2/NDUFS6 | 6 | FALSE | FALSE |
| robust_up | BP | GO:0003016 | respiratory system process | 2/1235 | 36/10880 | 0.927012986722027 | 0.999997914989212 | 0.999997914989212 | TTLL1/ADH5 | 2 | FALSE | FALSE |
| robust_up | BP | GO:0005978 | glycogen biosynthetic process | 2/1235 | 36/10880 | 0.927012986722027 | 0.999997914989212 | 0.999997914989212 | PPP1R3C/ACADM | 2 | FALSE | FALSE |
| robust_up | BP | GO:0009250 | glucan biosynthetic process | 2/1235 | 36/10880 | 0.927012986722027 | 0.999997914989212 | 0.999997914989212 | PPP1R3C/ACADM | 2 | FALSE | FALSE |
| robust_up | BP | GO:0009303 | rRNA transcription | 2/1235 | 36/10880 | 0.927012986722027 | 0.999997914989212 | 0.999997914989212 | SIRT7/GTF2H5 | 2 | FALSE | FALSE |
| robust_up | BP | GO:0032720 | negative regulation of tumor necrosis factor production | 2/1235 | 36/10880 | 0.927012986722027 | 0.999997914989212 | 0.999997914989212 | HDAC3/POMC | 2 | FALSE | FALSE |
| robust_up | BP | GO:0035272 | exocrine system development | 2/1235 | 36/10880 | 0.927012986722027 | 0.999997914989212 | 0.999997914989212 | CLCN2/WLS | 2 | FALSE | FALSE |
| robust_up | BP | GO:0048013 | ephrin receptor signaling pathway | 2/1235 | 36/10880 | 0.927012986722027 | 0.999997914989212 | 0.999997914989212 | PAK1/EPHA7 | 2 | FALSE | FALSE |
| robust_up | BP | GO:0050873 | brown fat cell differentiation | 2/1235 | 36/10880 | 0.927012986722027 | 0.999997914989212 | 0.999997914989212 | RGS2/NAPEPLD | 2 | FALSE | FALSE |
| robust_up | BP | GO:0051489 | regulation of filopodium assembly | 2/1235 | 36/10880 | 0.927012986722027 | 0.999997914989212 | 0.999997914989212 | FSCN1/AGRN | 2 | FALSE | FALSE |
| robust_up | BP | GO:0001942 | hair follicle development | 4/1235 | 61/10880 | 0.927038781883798 | 0.999997914989212 | 0.999997914989212 | EXT1/TMEM79/INHBA/GORAB | 4 | FALSE | FALSE |
| robust_up | BP | GO:0007422 | peripheral nervous system development | 4/1235 | 61/10880 | 0.927038781883798 | 0.999997914989212 | 0.999997914989212 | SERPINI1/SOD1/HAND2/GFRA3 | 4 | FALSE | FALSE |
| robust_up | BP | GO:0048661 | positive regulation of smooth muscle cell proliferation | 4/1235 | 61/10880 | 0.927038781883798 | 0.999997914989212 | 0.999997914989212 | MNAT1/PAK1/SKP2/ITGA2 | 4 | FALSE | FALSE |
| robust_up | BP | GO:1902893 | regulation of miRNA transcription | 4/1235 | 61/10880 | 0.927038781883798 | 0.999997914989212 | 0.999997914989212 | MYOCD/APLN/ESR1/NR3C1 | 4 | FALSE | FALSE |
| robust_up | BP | GO:0050678 | regulation of epithelial cell proliferation | 22/1235 | 252/10880 | 0.927552993702604 | 0.999997914989212 | 0.999997914989212 | SEMA5A/BAX/JAML/CCND1/HPN/MAGED1/ITGA4/APLN | 22 | FALSE | FALSE |
| robust_up | BP | GO:0021537 | telencephalon development | 16/1235 | 191/10880 | 0.927563884321628 | 0.999997914989212 | 0.999997914989212 | BAX/EXT1/HPRT1/DPCD/BBS2/TTC8/ATAT1/CCDC141/ | 16 | FALSE | FALSE |
| robust_up | BP | GO:0006887 | exocytosis | 21/1235 | 242/10880 | 0.927783115121636 | 0.999997914989212 | 0.999997914989212 | SCAMP5/CADPS/TMEM167B/BRSK1/SNPH/BICD1/VSNL1 | 21 | FALSE | FALSE |
| robust_up | BP | GO:0006890 | retrograde vesicle-mediated transport, Golgi to endopla | 3/1235 | 49/10880 | 0.927973832584069 | 0.999997914989212 | 0.999997914989212 | COPZ2/BNIP1/COG7 | 3 | FALSE | FALSE |
| robust_up | BP | GO:0010324 | membrane invagination | 3/1235 | 49/10880 | 0.927973832584069 | 0.999997914989212 | 0.999997914989212 | CLCN2/BIN2/ITGA2 | 3 | FALSE | FALSE |
| robust_up | BP | GO:0072028 | nephron morphogenesis | 3/1235 | 49/10880 | 0.927973832584069 | 0.999997914989212 | 0.999997914989212 | MAGED1/IRX3/FGF1 | 3 | FALSE | FALSE |
| robust_up | BP | GO:0072577 | endothelial cell apoptotic process | 3/1235 | 49/10880 | 0.927973832584069 | 0.999997914989212 | 0.999997914989212 | SEMA5A/ITGA4/F3 | 3 | FALSE | FALSE |
| robust_up | BP | GO:0140632 | canonical inflammasome complex assembly | 3/1235 | 49/10880 | 0.927973832584069 | 0.999997914989212 | 0.999997914989212 | ATAT1/KCNK13/CARD8 | 3 | FALSE | FALSE |
| robust_up | BP | GO:0042116 | macrophage activation | 5/1235 | 73/10880 | 0.928499972518703 | 0.999997914989212 | 0.999997914989212 | PTPRC/CLU/IFNGR2/SNCA/CD74 | 5 | FALSE | FALSE |
| robust_up | BP | GO:0046364 | monosaccharide biosynthetic process | 5/1235 | 73/10880 | 0.928499972518703 | 0.999997914989212 | 0.999997914989212 | ACADM/SLC25A11/SIRT7/SESN2/NR3C1 | 5 | FALSE | FALSE |
| robust_up | BP | GO:0001573 | ganglioside metabolic process | 1/1235 | 22/10880 | 0.929590531139856 | 0.999997914989212 | 0.999997914989212 | B4GALNT1 | 1 | FALSE | FALSE |
| robust_up | BP | GO:0002043 | blood vessel endothelial cell proliferation involved in sp | 1/1235 | 22/10880 | 0.929590531139856 | 0.999997914989212 | 0.999997914989212 | SEMA5A | 1 | FALSE | FALSE |
| robust_up | BP | GO:0002446 | neutrophil mediated immunity | 1/1235 | 22/10880 | 0.929590531139856 | 0.999997914989212 | 0.999997914989212 | POMC | 1 | FALSE | FALSE |
| robust_up | BP | GO:0003209 | cardiac atrium morphogenesis | 1/1235 | 22/10880 | 0.929590531139856 | 0.999997914989212 | 0.999997914989212 | TBX5 | 1 | FALSE | FALSE |
| robust_up | BP | GO:0006829 | zinc ion transport | 1/1235 | 22/10880 | 0.929590531139856 | 0.999997914989212 | 0.999997914989212 | SLC30A1 | 1 | FALSE | FALSE |
| robust_up | BP | GO:0016226 | iron-sulfur cluster assembly | 1/1235 | 22/10880 | 0.929590531139856 | 0.999997914989212 | 0.999997914989212 | ISCA2 | 1 | FALSE | FALSE |
| robust_up | BP | GO:0022038 | corpus callosum development | 1/1235 | 22/10880 | 0.929590531139856 | 0.999997914989212 | 0.999997914989212 | WDR37 | 1 | FALSE | FALSE |
| robust_up | BP | GO:0031163 | metallo-sulfur cluster assembly | 1/1235 | 22/10880 | 0.929590531139856 | 0.999997914989212 | 0.999997914989212 | ISCA2 | 1 | FALSE | FALSE |
| robust_up | BP | GO:0032733 | positive regulation of interleukin-10 production | 1/1235 | 22/10880 | 0.929590531139856 | 0.999997914989212 | 0.999997914989212 | ISG15 | 1 | FALSE | FALSE |
| robust_up | BP | GO:0033135 | regulation of peptidyl-serine phosphorylation | 1/1235 | 22/10880 | 0.929590531139856 | 0.999997914989212 | 0.999997914989212 | GADD45A | 1 | FALSE | FALSE |
| robust_up | BP | GO:0033962 | P-body assembly | 1/1235 | 22/10880 | 0.929590531139856 | 0.999997914989212 | 0.999997914989212 | LSM4 | 1 | FALSE | FALSE |
| robust_up | BP | GO:0034472 | snRNA 3'-end processing | 1/1235 | 22/10880 | 0.929590531139856 | 0.999997914989212 | 0.999997914989212 | INTS9 | 1 | FALSE | FALSE |
| robust_up | BP | GO:0036303 | lymph vessel morphogenesis | 1/1235 | 22/10880 | 0.929590531139856 | 0.999997914989212 | 0.999997914989212 | VEGFC | 1 | FALSE | FALSE |
| robust_up | BP | GO:0045777 | positive regulation of blood pressure | 1/1235 | 22/10880 | 0.929590531139856 | 0.999997914989212 | 0.999997914989212 | ADH5 | 1 | FALSE | FALSE |
| robust_up | BP | GO:0046006 | regulation of activated T cell proliferation | 1/1235 | 22/10880 | 0.929590531139856 | 0.999997914989212 | 0.999997914989212 | GPAM | 1 | FALSE | FALSE |
| robust_up | BP | GO:0048011 | neurotrophin TRK receptor signaling pathway | 1/1235 | 22/10880 | 0.929590531139856 | 0.999997914989212 | 0.999997914989212 | DOK5 | 1 | FALSE | FALSE |
| robust_up | BP | GO:0048048 | embryonic eye morphogenesis | 1/1235 | 22/10880 | 0.929590531139856 | 0.999997914989212 | 0.999997914989212 | KDM2B | 1 | FALSE | FALSE |
| robust_up | BP | GO:0048741 | skeletal muscle fiber development | 1/1235 | 22/10880 | 0.929590531139856 | 0.999997914989212 | 0.999997914989212 | HDAC9 | 1 | FALSE | FALSE |
| robust_up | BP | GO:0051043 | regulation of membrane protein ectodomain proteolysis | 1/1235 | 22/10880 | 0.929590531139856 | 0.999997914989212 | 0.999997914989212 | ADAM8 | 1 | FALSE | FALSE |
| robust_up | BP | GO:0051882 | mitochondrial depolarization | 1/1235 | 22/10880 | 0.929590531139856 | 0.999997914989212 | 0.999997914989212 | IFI6 | 1 | FALSE | FALSE |
| robust_up | BP | GO:0060155 | platelet dense granule organization | 1/1235 | 22/10880 | 0.929590531139856 | 0.999997914989212 | 0.999997914989212 | HPS4 | 1 | FALSE | FALSE |
| robust_up | BP | GO:0071577 | zinc ion transmembrane transport | 1/1235 | 22/10880 | 0.929590531139856 | 0.999997914989212 | 0.999997914989212 | SLC30A1 | 1 | FALSE | FALSE |
| robust_up | BP | GO:0071715 | icosanoid transport | 1/1235 | 22/10880 | 0.929590531139856 | 0.999997914989212 | 0.999997914989212 | SLCO2B1 | 1 | FALSE | FALSE |
| robust_up | BP | GO:0090594 | inflammatory response to wounding | 1/1235 | 22/10880 | 0.929590531139856 | 0.999997914989212 | 0.999997914989212 | MDK | 1 | FALSE | FALSE |
| robust_up | BP | GO:1900027 | regulation of ruffle assembly | 1/1235 | 22/10880 | 0.929590531139856 | 0.999997914989212 | 0.999997914989212 | EVL | 1 | FALSE | FALSE |
| robust_up | BP | GO:0048562 | embryonic organ morphogenesis | 14/1235 | 171/10880 | 0.929995820413037 | 0.999997914989212 | 0.999997914989212 | IRX5/HPN/BLOC1S5/CCDC40/SOD1/FZD2/HAND2/KDM2 | 14 | FALSE | FALSE |
| robust_up | BP | GO:0051961 | negative regulation of nervous system development | 7/1235 | 96/10880 | 0.930068205683986 | 0.999997914989212 | 0.999997914989212 | SEMA5A/SORL1/THY1/B2M/EPHA7/PTN/SEMA6C | 7 | FALSE | FALSE |
| robust_up | BP | GO:0030307 | positive regulation of cell growth | 9/1235 | 118/10880 | 0.930205040395451 | 0.999997914989212 | 0.999997914989212 | SEMA5A/DNPH1/HPN/PAK1/PSMD10/KDM2B/SLC23A2/ | 9 | FALSE | FALSE |
| robust_up | BP | GO:0050900 | leukocyte migration | 20/1235 | 233/10880 | 0.931147574910208 | 0.999997914989212 | 0.999997914989212 | JAM3/SELL/PODXL2/JAML/EXT1/THY1/IL34/SPN/CXCL | 20 | FALSE | FALSE |
| robust_up | BP | GO:1990823 | response to leukemia inhibitory factor | 6/1235 | 85/10880 | 0.931172049036142 | 0.999997914989212 | 0.999997914989212 | EXT1/PRDM5/PCOLCE2/EIF4A2/VEGFC/SPOCK2 | 6 | FALSE | FALSE |
| robust_up | BP | GO:0007162 | negative regulation of cell adhesion | 18/1235 | 213/10880 | 0.932301151525671 | 0.999997914989212 | 0.999997914989212 | JAM3/SEMA5A/APOA1/SPN/GBP1/PLXNC1/PTPRC/TSPA | 18 | FALSE | FALSE |
| robust_up | BP | GO:0006140 | regulation of nucleotide metabolic process | 4/1235 | 62/10880 | 0.932538258959673 | 0.999997914989212 | 0.999997914989212 | UCHL1/DNAJC30/IER3/NDUFC2 | 4 | FALSE | FALSE |
| robust_up | BP | GO:0008333 | endosome to lysosome transport | 4/1235 | 62/10880 | 0.932538258959673 | 0.999997914989212 | 0.999997914989212 | KIF13A/VIPAS39/TRAK1/BIN1 | 4 | FALSE | FALSE |
| robust_up | BP | GO:0061614 | miRNA transcription | 4/1235 | 62/10880 | 0.932538258959673 | 0.999997914989212 | 0.999997914989212 | MYOCD/APLN/ESR1/NR3C1 | 4 | FALSE | FALSE |
| robust_up | BP | GO:1900542 | regulation of purine nucleotide metabolic process | 4/1235 | 62/10880 | 0.932538258959673 | 0.999997914989212 | 0.999997914989212 | UCHL1/DNAJC30/IER3/NDUFC2 | 4 | FALSE | FALSE |

| set | ONTOLOGY | ID | Description | GeneRatio | BgRatio | pvalue | p.adjust | qvalue | geneID | Count | contains_NPPA | contains_NPPB |
| --- | --- | --- | --- | --- | --- | --- | --- | --- | --- | --- | --- | --- |
| robust_up | BP | GO:2000177 | regulation of neural precursor cell proliferation | 4/1235 | 62/10880 | 0.932538258959673 | 0.999997914989212 | 0.999997914989212 | MDK/VEGFC/PTN/KDM2B | 4 | FALSE | FALSE |
| robust_up | BP | GO:0043588 | skin development | 12/1235 | 151/10880 | 0.933505973623032 | 0.999997914989212 | 0.999997914989212 | EXT1/ARRDC3/PIP5K1A/WDR48/STMN1/HDAC3/TMEM7 | 12 | FALSE | FALSE |
| robust_up | BP | GO:0062012 | regulation of small molecule metabolic process | 21/1235 | 244/10880 | 0.93363737631105 | 0.999997914989212 | 0.999997914989212 | APOA1/TYSND1/ACADM/FMO4/CLCN2/SIRT7/UCHL1/SE | 21 | FALSE | FALSE |
| robust_up | BP | GO:0032729 | positive regulation of type II interferon production | 2/1235 | 37/10880 | 0.933842414736394 | 0.999997914989212 | 0.999997914989212 | ISG15/BTN3A1 | 2 | FALSE | FALSE |
| robust_up | BP | GO:0032881 | regulation of polysaccharide metabolic process | 2/1235 | 37/10880 | 0.933842414736394 | 0.999997914989212 | 0.999997914989212 | PPP1R3C/POMC | 2 | FALSE | FALSE |
| robust_up | BP | GO:0042398 | modified amino acid biosynthetic process | 2/1235 | 37/10880 | 0.933842414736394 | 0.999997914989212 | 0.999997914989212 | GATM/ACADM | 2 | FALSE | FALSE |
| robust_up | BP | GO:0046627 | negative regulation of insulin receptor signaling pathway | 2/1235 | 37/10880 | 0.933842414736394 | 0.999997914989212 | 0.999997914989212 | RBX1/PIP4K2B | 2 | FALSE | FALSE |
| robust_up | BP | GO:0048704 | embryonic skeletal system morphogenesis | 2/1235 | 37/10880 | 0.933842414736394 | 0.999997914989212 | 0.999997914989212 | IRX5/FLVCR1 | 2 | FALSE | FALSE |
| robust_up | BP | GO:0051445 | regulation of meiotic cell cycle | 2/1235 | 37/10880 | 0.933842414736394 | 0.999997914989212 | 0.999997914989212 | CDC25A/CDC23 | 2 | FALSE | FALSE |
| robust_up | BP | GO:0070098 | chemokine-mediated signaling pathway | 2/1235 | 37/10880 | 0.933842414736394 | 0.999997914989212 | 0.999997914989212 | CXCL9/CIB1 | 2 | FALSE | FALSE |
| robust_up | BP | GO:1903115 | regulation of actin filament-based movement | 2/1235 | 37/10880 | 0.933842414736394 | 0.999997914989212 | 0.999997914989212 | SUMO1/BIN1 | 2 | FALSE | FALSE |
| robust_up | BP | GO:0031648 | protein destabilization | 3/1235 | 50/10880 | 0.933935001194682 | 0.999997914989212 | 0.999997914989212 | FBXO4/GGA3/SNCA | 3 | FALSE | FALSE |
| robust_up | BP | GO:0034329 | cell junction assembly | 33/1235 | 364/10880 | 0.934446047874503 | 0.999997914989212 | 0.999997914989212 | JAM3/COLQ/THY1/COL16A1/LIN7B/PIP5K1A/IL1RAP/P | 33 | FALSE | FALSE |
| robust_up | BP | GO:0060541 | respiratory system development | 13/1235 | 162/10880 | 0.935021077835028 | 0.999997914989212 | 0.999997914989212 | MYOCD/EXT1/MME/CCDC40/ATXN1/CLCN2/HSD11B1/F | 13 | FALSE | FALSE |
| robust_up | BP | GO:0015918 | sterol transport | 6/1235 | 86/10880 | 0.935725128014061 | 0.999997914989212 | 0.999997914989212 | APOA1/VPS52/OSBPL7/CLU/ARV1/SCP2 | 6 | FALSE | FALSE |
| robust_up | BP | GO:0050868 | negative regulation of T cell activation | 6/1235 | 86/10880 | 0.935725128014061 | 0.999997914989212 | 0.999997914989212 | SPN/TSPAN32/MDK/GNRH1/CD74/LGALS1 | 6 | FALSE | FALSE |
| robust_up | BP | GO:1902806 | regulation of cell cycle G1/S phase transition | 11/1235 | 141/10880 | 0.935769581544289 | 0.999997914989212 | 0.999997914989212 | CCND1/RPS27L/PRMT2/DACT1/MNAT1/ECD/CCND2/INH | 11 | FALSE | FALSE |
| robust_up | BP | GO:0016055 | Wnt signaling pathway | 32/1235 | 355/10880 | 0.936439442439951 | 0.999997914989212 | 0.999997914989212 | SEMA5A/MDFIC/EXT1/NPPA/CCND1/KLHL12/CRBN/TCF7 | 32 | TRUE | FALSE |
| robust_up | BP | GO:0002573 | myeloid leukocyte differentiation | 14/1235 | 173/10880 | 0.936646148803681 | 0.999997914989212 | 0.999997914989212 | IL34/INPP5D/LRRC17/GAB3/IRF7/MFSD8/INHBA/CASP8/ | 14 | FALSE | FALSE |
| robust_up | BP | GO:0048588 | developmental cell growth | 14/1235 | 173/10880 | 0.936646148803681 | 0.999997914989212 | 0.999997914989212 | SEMA5A/EXT1/RGS2/NPPA/IMPACT/PRMT2/ITGA4/SEM | 14 | TRUE | FALSE |
| robust_up | BP | GO:0019722 | calcium-mediated signaling | 12/1235 | 152/10880 | 0.936949658465167 | 0.999997914989212 | 0.999997914989212 | TNNI3/GBP1/HOMER2/NOS1/PTPRC/CAMTA1/BNIP1/CA | 12 | FALSE | FALSE |
| robust_up | BP | GO:0022613 | ribonucleoprotein complex biogenesis | 39/1235 | 424/10880 | 0.93702230262747 | 0.999997914989212 | 0.999997914989212 | SCAF11/RPS27L/SNRPB2/C1D/SF3B6/EIF2D/DENR/DDX | 39 | FALSE | FALSE |
| robust_up | BP | GO:0033044 | regulation of chromosome organization | 16/1235 | 194/10880 | 0.937142555707195 | 0.999997914989212 | 0.999997914989212 | PARP3/FBXO4/MAD2L1/PNKP/HNRNPD/RUVBL1/CDC23 | 16 | FALSE | FALSE |
| robust_up | BP | GO:0009268 | response to pH | 1/1235 | 23/10880 | 0.937598975977053 | 0.999997914989212 | 0.999997914989212 | LGMN | 1 | FALSE | FALSE |
| robust_up | BP | GO:0030574 | collagen catabolic process | 1/1235 | 23/10880 | 0.937598975977053 | 0.999997914989212 | 0.999997914989212 | MMP15 | 1 | FALSE | FALSE |
| robust_up | BP | GO:0032414 | positive regulation of ion transmembrane transporter ac | 1/1235 | 23/10880 | 0.937598975977053 | 0.999997914989212 | 0.999997914989212 | CACNB3 | 1 | FALSE | FALSE |
| robust_up | BP | GO:0034250 | positive regulation of amide metabolic process | 1/1235 | 23/10880 | 0.937598975977053 | 0.999997914989212 | 0.999997914989212 | CLU | 1 | FALSE | FALSE |
| robust_up | BP | GO:0042572 | retinol metabolic process | 1/1235 | 23/10880 | 0.937598975977053 | 0.999997914989212 | 0.999997914989212 | PNPLA4 | 1 | FALSE | FALSE |
| robust_up | BP | GO:0043268 | positive regulation of potassium ion transport | 1/1235 | 23/10880 | 0.937598975977053 | 0.999997914989212 | 0.999997914989212 | NPPA | 1 | TRUE | FALSE |
| robust_up | BP | GO:0045540 | regulation of cholesterol biosynthetic process | 1/1235 | 23/10880 | 0.937598975977053 | 0.999997914989212 | 0.999997914989212 | FGF1 | 1 | FALSE | FALSE |
| robust_up | BP | GO:0045840 | positive regulation of mitotic nuclear division | 1/1235 | 23/10880 | 0.937598975977053 | 0.999997914989212 | 0.999997914989212 | CDC23 | 1 | FALSE | FALSE |
| robust_up | BP | GO:0046164 | alcohol catabolic process | 1/1235 | 23/10880 | 0.937598975977053 | 0.999997914989212 | 0.999997914989212 | TKFC | 1 | FALSE | FALSE |
| robust_up | BP | GO:0048679 | regulation of axon regeneration | 1/1235 | 23/10880 | 0.937598975977053 | 0.999997914989212 | 0.999997914989212 | PTN | 1 | FALSE | FALSE |
| robust_up | BP | GO:0048854 | brain morphogenesis | 1/1235 | 23/10880 | 0.937598975977053 | 0.999997914989212 | 0.999997914989212 | BBS2 | 1 | FALSE | FALSE |
| robust_up | BP | GO:0061036 | positive regulation of cartilage development | 1/1235 | 23/10880 | 0.937598975977053 | 0.999997914989212 | 0.999997914989212 | MDK | 1 | FALSE | FALSE |
| robust_up | BP | GO:0061615 | glycolytic process through fructose-6-phosphate | 1/1235 | 23/10880 | 0.937598975977053 | 0.999997914989212 | 0.999997914989212 | PFKL | 1 | FALSE | FALSE |
| robust_up | BP | GO:0106118 | regulation of sterol biosynthetic process | 1/1235 | 23/10880 | 0.937598975977053 | 0.999997914989212 | 0.999997914989212 | FGF1 | 1 | FALSE | FALSE |
| robust_up | BP | GO:0110154 | RNA decapping | 1/1235 | 23/10880 | 0.937598975977053 | 0.999997914989212 | 0.999997914989212 | DCP2 | 1 | FALSE | FALSE |
| robust_up | BP | GO:0150077 | regulation of neuroinflammatory response | 1/1235 | 23/10880 | 0.937598975977053 | 0.999997914989212 | 0.999997914989212 | PTPRC | 1 | FALSE | FALSE |
| robust_up | BP | GO:1902894 | negative regulation of miRNA transcription | 1/1235 | 23/10880 | 0.937598975977053 | 0.999997914989212 | 0.999997914989212 | ESR1 | 1 | FALSE | FALSE |
| robust_up | BP | GO:1904292 | regulation of ERAD pathway | 1/1235 | 23/10880 | 0.937598975977053 | 0.999997914989212 | 0.999997914989212 | UBQLN2 | 1 | FALSE | FALSE |
| robust_up | BP | GO:0003151 | outflow tract morphogenesis | 4/1235 | 63/10880 | 0.937659754798431 | 0.999997914989212 | 0.999997914989212 | FZD1/FZD2/HAND2/MEF2C | 4 | FALSE | FALSE |
| robust_up | BP | GO:0034728 | nucleosome organization | 4/1235 | 63/10880 | 0.937659754798431 | 0.999997914989212 | 0.999997914989212 | NAP1L3/NAP1L2/SMARCE1/HMGB2 | 4 | FALSE | FALSE |
| robust_up | BP | GO:0035418 | protein localization to synapse | 4/1235 | 63/10880 | 0.937659754798431 | 0.999997914989212 | 0.999997914989212 | HSPB1/CACNA2D2/DLG2/BSN | 4 | FALSE | FALSE |
| robust_up | BP | GO:0045833 | negative regulation of lipid metabolic process | 4/1235 | 63/10880 | 0.937659754798431 | 0.999997914989212 | 0.999997914989212 | SORL1/FMO4/SIRT4/CCDC3 | 4 | FALSE | FALSE |
| robust_up | BP | GO:0060395 | SMAD protein signal transduction | 4/1235 | 63/10880 | 0.937659754798431 | 0.999997914989212 | 0.999997914989212 | PMEPA1/ACVR2A/INHBA/PIN1 | 4 | FALSE | FALSE |
| robust_up | BP | GO:0099068 | postsynapse assembly | 4/1235 | 63/10880 | 0.937659754798431 | 0.999997914989212 | 0.999997914989212 | IL1RAP/ARHGAP33/DOCK10/CPEB3 | 4 | FALSE | FALSE |
| robust_up | BP | GO:2000036 | regulation of stem cell population maintenance | 4/1235 | 63/10880 | 0.937659754798431 | 0.999997914989212 | 0.999997914989212 | CNOT3/PTN/KDM2B/SMARCE1 | 4 | FALSE | FALSE |
| robust_up | BP | GO:0009154 | purine ribonucleotide catabolic process | 8/1235 | 109/10880 | 0.937981075948529 | 0.999997914989212 | 0.999997914989212 | HPRT1/XPO4/PFKL/GAPDH/UCHL1/IER3/MFSD8/NT5E | 8 | FALSE | FALSE |
| robust_up | BP | GO:0042129 | regulation of T cell proliferation | 8/1235 | 109/10880 | 0.937981075948529 | 0.999997914989212 | 0.999997914989212 | SPN/PTPRC/TSPAN32/CCDC88B/GNRH1/HLA-DMB/GPAM | 8 | FALSE | FALSE |
| robust_up | BP | GO:0001843 | neural tube closure | 5/1235 | 75/10880 | 0.938209322645481 | 0.999997914989212 | 0.999997914989212 | PRKACB/MKS1/KDM2B/CTHRC1/SPECC1L | 5 | FALSE | FALSE |
| robust_up | BP | GO:0033045 | regulation of sister chromatid segregation | 5/1235 | 75/10880 | 0.938209322645481 | 0.999997914989212 | 0.999997914989212 | MAD2L1/CDC23/SMARCE1/CCNB1/BRD7 | 5 | FALSE | FALSE |
| robust_up | BP | GO:0060606 | tube closure | 5/1235 | 75/10880 | 0.938209322645481 | 0.999997914989212 | 0.999997914989212 | PRKACB/MKS1/KDM2B/CTHRC1/SPECC1L | 5 | FALSE | FALSE |
| robust_up | BP | GO:0072009 | nephron epithelium development | 5/1235 | 75/10880 | 0.938209322645481 | 0.999997914989212 | 0.999997914989212 | EXT1/MAGED1/IRX3/FGF1/MEF2C | 5 | FALSE | FALSE |
| robust_up | BP | GO:0034762 | regulation of transmembrane transport | 23/1235 | 266/10880 | 0.938394949012398 | 0.999997914989212 | 0.999997914989212 | BAX/CLTCL1/RGS2/NPPA/SLC25A27/THY1/CRBN/CXCL9 | 23 | TRUE | FALSE |
| robust_up | BP | GO:0000045 | autophagosome assembly | 10/1235 | 131/10880 | 0.938442927684978 | 0.999997914989212 | 0.999997914989212 | GABARAPL2/TP53INP1/ATG4C/RBX1/CASP8/NSFL1C/IF | 10 | FALSE | FALSE |
| robust_up | BP | GO:1904018 | positive regulation of vasculature development | 10/1235 | 131/10880 | 0.938442927684978 | 0.999997914989212 | 0.999997914989212 | SEMA5A/HSPB1/SMOC2/ITGAX/PDCD6/MDK/F3/S100A1 | 10 | FALSE | FALSE |
| robust_up | BP | GO:0007043 | cell-cell junction assembly | 7/1235 | 98/10880 | 0.938577545102838 | 0.999997914989212 | 0.999997914989212 | JAM3/NPHP1/CDH24/IRX3/FSCN1/PATJ/TBX5 | 7 | FALSE | FALSE |
| robust_up | BP | GO:0010927 | cellular component assembly involved in morphogenesis | 7/1235 | 98/10880 | 0.938577545102838 | 0.999997914989212 | 0.999997914989212 | FHOD3/MYL2/TENM4/PGM5/KIAA0319L/MYOM2/TNNT | 7 | FALSE | FALSE |
| robust_up | BP | GO:0032989 | cellular anatomical entity morphogenesis | 7/1235 | 98/10880 | 0.938577545102838 | 0.999997914989212 | 0.999997914989212 | FHOD3/MYL2/TENM4/PGM5/KIAA0319L/MYOM2/TNNT | 7 | FALSE | FALSE |
| robust_up | BP | GO:1903432 | regulation of TORC1 signaling | 7/1235 | 98/10880 | 0.938577545102838 | 0.999997914989212 | 0.999997914989212 | PRKACB/SESN2/PRMT1/RBX1/USP4/UBE2D1/LAMTOR4 | 7 | FALSE | FALSE |
| robust_up | BP | GO:0010586 | miRNA metabolic process | 6/1235 | 87/10880 | 0.940008849007259 | 0.999997914989212 | 0.999997914989212 | MYOCD/APLN/AGO4/ESR1/AGO1/NR3C1 | 6 | FALSE | FALSE |

| set | ONTOLOGY | ID | Description | GeneRatio | BgRatio | pvalue | p.adjust | qvalue | geneID | Count | contains_NPPA | contains_NPPB |
|---|---|---|---|---|---|---|---|---|---|---|---|---|
| robust_up | BP | GO:0051345 | positive regulation of hydrolase activity | 6/1235 | 87/10880 | 0.940008849007259 | 0.999997914989212 | 0.999997914989212 | CCDC125/THY1/PIP5K1A/FGFR3/AGRN/DOCK10 | 6 | FALSE | FALSE |
| robust_up | BP | GO:0009311 | oligosaccharide metabolic process | 2/1235 | 38/10880 | 0.940063375825136 | 0.999997914989212 | 0.999997914989212 | GAL3ST3/B3GALNT1 | 2 | FALSE | FALSE |
| robust_up | BP | GO:0030488 | tRNA methylation | 2/1235 | 38/10880 | 0.940063375825136 | 0.999997914989212 | 0.999997914989212 | GTPBP3/TRMT10A | 2 | FALSE | FALSE |
| robust_up | BP | GO:0031103 | axon regeneration | 2/1235 | 38/10880 | 0.940063375825136 | 0.999997914989212 | 0.999997914989212 | PTN/NREP | 2 | FALSE | FALSE |
| robust_up | BP | GO:0061005 | cell differentiation involved in kidney development | 2/1235 | 38/10880 | 0.940063375825136 | 0.999997914989212 | 0.999997914989212 | EXT1/MEF2C | 2 | FALSE | FALSE |
| robust_up | BP | GO:0099084 | postsynaptic specialization organization | 2/1235 | 38/10880 | 0.940063375825136 | 0.999997914989212 | 0.999997914989212 | IL1RAP/SLC30A1 | 2 | FALSE | FALSE |
| robust_up | BP | GO:0140719 | constitutive heterochromatin formation | 2/1235 | 38/10880 | 0.940063375825136 | 0.999997914989212 | 0.999997914989212 | SMYD5/MAEL | 2 | FALSE | FALSE |
| robust_up | BP | GO:1900077 | negative regulation of cellular response to insulin stimul | 2/1235 | 38/10880 | 0.940063375825136 | 0.999997914989212 | 0.999997914989212 | RBX1/PIP4K2B | 2 | FALSE | FALSE |
| robust_up | BP | GO:1903556 | negative regulation of tumor necrosis factor superfamily | 2/1235 | 38/10880 | 0.940063375825136 | 0.999997914989212 | 0.999997914989212 | HDAC3/POMC | 2 | FALSE | FALSE |
| robust_up | BP | GO:1903670 | regulation of sprouting angiogenesis | 2/1235 | 38/10880 | 0.940063375825136 | 0.999997914989212 | 0.999997914989212 | S100A1/FGF1 | 2 | FALSE | FALSE |
| robust_up | BP | GO:0030072 | peptide hormone secretion | 12/1235 | 153/10880 | 0.940238789917114 | 0.999997914989212 | 0.999997914989212 | VSNL1/DYNLL1/NR0B2/PFKL/APLN/UQCC2/SIRT4/GPR2 | 12 | FALSE | FALSE |
| robust_up | BP | GO:0007041 | lysosomal transport | 9/1235 | 121/10880 | 0.941590961990885 | 0.999997914989212 | 0.999997914989212 | KIF13A/SORL1/VPS52/NAGPA/VIPAS39/CLU/GGA3/TRAK | 9 | FALSE | FALSE |
| robust_up | BP | GO:0006893 | Golgi to plasma membrane transport | 4/1235 | 64/10880 | 0.942425345263981 | 0.999997914989212 | 0.999997914989212 | KIF13A/BBS2/LYPLAL1/GGA3 | 4 | FALSE | FALSE |
| robust_up | BP | GO:0022404 | molting cycle process | 4/1235 | 64/10880 | 0.942425345263981 | 0.999997914989212 | 0.999997914989212 | EXT1/TMEM79/INHBA/GORAB | 4 | FALSE | FALSE |
| robust_up | BP | GO:0022405 | hair cycle process | 4/1235 | 64/10880 | 0.942425345263981 | 0.999997914989212 | 0.999997914989212 | EXT1/TMEM79/INHBA/GORAB | 4 | FALSE | FALSE |
| robust_up | BP | GO:0032465 | regulation of cytokinesis | 4/1235 | 64/10880 | 0.942425345263981 | 0.999997914989212 | 0.999997914989212 | KIF13A/KLHL13/CETN2/PIN1 | 4 | FALSE | FALSE |
| robust_up | BP | GO:0042157 | lipoprotein metabolic process | 4/1235 | 64/10880 | 0.942425345263981 | 0.999997914989212 | 0.999997914989212 | APOA1/APOL6/RABL3/ABHD10 | 4 | FALSE | FALSE |
| robust_up | BP | GO:0051893 | regulation of focal adhesion assembly | 4/1235 | 64/10880 | 0.942425345263981 | 0.999997914989212 | 0.999997914989212 | THY1/COL16A1/PHLDB2/LIMCH1 | 4 | FALSE | FALSE |
| robust_up | BP | GO:0060411 | cardiac septum morphogenesis | 4/1235 | 64/10880 | 0.942425345263981 | 0.999997914989212 | 0.999997914989212 | FZD1/MKS1/FZD2/TBX5 | 4 | FALSE | FALSE |
| robust_up | BP | GO:0090109 | regulation of cell-substrate junction assembly | 4/1235 | 64/10880 | 0.942425345263981 | 0.999997914989212 | 0.999997914989212 | THY1/COL16A1/PHLDB2/LIMCH1 | 4 | FALSE | FALSE |
| robust_up | BP | GO:0036465 | synaptic vesicle recycling | 5/1235 | 76/10880 | 0.942605470367691 | 0.999997914989212 | 0.999997914989212 | AP3M2/MX2/MX1/SNCA/BIN1 | 5 | FALSE | FALSE |
| robust_up | BP | GO:2001237 | negative regulation of extrinsic apoptotic signaling path | 5/1235 | 76/10880 | 0.942605470367691 | 0.999997914989212 | 0.999997914989212 | UNC5B/IFI6/NOL3/ARHGEF2/HMGB2 | 5 | FALSE | FALSE |
| robust_up | BP | GO:0006941 | striated muscle contraction | 12/1235 | 154/10880 | 0.943378665677405 | 0.999997914989212 | 0.999997914989212 | SCN2B/RGS2/NPPA/MYL2/TNNI3/TNNI1/SUMO1/NOS1/ | 12 | TRUE | FALSE |
| robust_up | BP | GO:0010812 | negative regulation of cell-substrate adhesion | 3/1235 | 52/10880 | 0.944514306534078 | 0.999997914989212 | 0.999997914989212 | GBP1/PHLDB2/FZD7 | 3 | FALSE | FALSE |
| robust_up | BP | GO:0042310 | vasoconstriction | 3/1235 | 52/10880 | 0.944514306534078 | 0.999997914989212 | 0.999997914989212 | BBS2/ITGA4/APLN | 3 | FALSE | FALSE |
| robust_up | BP | GO:0048010 | vascular endothelial growth factor receptor signaling p | 3/1235 | 52/10880 | 0.944514306534078 | 0.999997914989212 | 0.999997914989212 | HSPB1/PDCD6/VEGFC | 3 | FALSE | FALSE |
| robust_up | BP | GO:2000630 | positive regulation of miRNA metabolic process | 3/1235 | 52/10880 | 0.944514306534078 | 0.999997914989212 | 0.999997914989212 | MYOCD/APLN/NR3C1 | 3 | FALSE | FALSE |
| robust_up | BP | GO:0000470 | maturation of LSU-rRNA | 1/1235 | 24/10880 | 0.944697185857161 | 0.999997914989212 | 0.999997914989212 | NSA2 | 1 | FALSE | FALSE |
| robust_up | BP | GO:0000578 | embryonic axis specification | 1/1235 | 24/10880 | 0.944697185857161 | 0.999997914989212 | 0.999997914989212 | CXXC4 | 1 | FALSE | FALSE |
| robust_up | BP | GO:0006346 | DNA methylation-dependent constitutive heterochroma | 1/1235 | 24/10880 | 0.944697185857161 | 0.999997914989212 | 0.999997914989212 | MAEL | 1 | FALSE | FALSE |
| robust_up | BP | GO:0006972 | hyperosmotic response | 1/1235 | 24/10880 | 0.944697185857161 | 0.999997914989212 | 0.999997914989212 | ARHGEF2 | 1 | FALSE | FALSE |
| robust_up | BP | GO:0007097 | nuclear migration | 1/1235 | 24/10880 | 0.944697185857161 | 0.999997914989212 | 0.999997914989212 | DOCK7 | 1 | FALSE | FALSE |
| robust_up | BP | GO:0016202 | regulation of striated muscle tissue development | 1/1235 | 24/10880 | 0.944697185857161 | 0.999997914989212 | 0.999997914989212 | MEF2C | 1 | FALSE | FALSE |
| robust_up | BP | GO:0019083 | viral transcription | 1/1235 | 24/10880 | 0.944697185857161 | 0.999997914989212 | 0.999997914989212 | MDFIC | 1 | FALSE | FALSE |
| robust_up | BP | GO:0021532 | neural tube patterning | 1/1235 | 24/10880 | 0.944697185857161 | 0.999997914989212 | 0.999997914989212 | KDM2B | 1 | FALSE | FALSE |
| robust_up | BP | GO:0022011 | myelination in peripheral nervous system | 1/1235 | 24/10880 | 0.944697185857161 | 0.999997914989212 | 0.999997914989212 | SOD1 | 1 | FALSE | FALSE |
| robust_up | BP | GO:0032292 | peripheral nervous system axon ensheathment | 1/1235 | 24/10880 | 0.944697185857161 | 0.999997914989212 | 0.999997914989212 | SOD1 | 1 | FALSE | FALSE |
| robust_up | BP | GO:0032785 | negative regulation of DNA-templated transcription, elo | 1/1235 | 24/10880 | 0.944697185857161 | 0.999997914989212 | 0.999997914989212 | RECQL5 | 1 | FALSE | FALSE |
| robust_up | BP | GO:0035751 | regulation of lysosomal lumen pH | 1/1235 | 24/10880 | 0.944697185857161 | 0.999997914989212 | 0.999997914989212 | TMEM9 | 1 | FALSE | FALSE |
| robust_up | BP | GO:0035872 | nucleotide-binding domain, leucine rich repeat containi | 1/1235 | 24/10880 | 0.944697185857161 | 0.999997914989212 | 0.999997914989212 | NOD1 | 1 | FALSE | FALSE |
| robust_up | BP | GO:0038094 | Fc-gamma receptor signaling pathway | 1/1235 | 24/10880 | 0.944697185857161 | 0.999997914989212 | 0.999997914989212 | PAK1 | 1 | FALSE | FALSE |
| robust_up | BP | GO:0043921 | host-mediated perturbation of viral transcription | 1/1235 | 24/10880 | 0.944697185857161 | 0.999997914989212 | 0.999997914989212 | HPN | 1 | FALSE | FALSE |
| robust_up | BP | GO:0046471 | phosphatidylglycerol metabolic process | 1/1235 | 24/10880 | 0.944697185857161 | 0.999997914989212 | 0.999997914989212 | GPAM | 1 | FALSE | FALSE |
| robust_up | BP | GO:0046640 | regulation of alpha-beta T cell proliferation | 1/1235 | 24/10880 | 0.944697185857161 | 0.999997914989212 | 0.999997914989212 | PTPRC | 1 | FALSE | FALSE |
| robust_up | BP | GO:0046685 | response to arsenic-containing substance | 1/1235 | 24/10880 | 0.944697185857161 | 0.999997914989212 | 0.999997914989212 | FECH | 1 | FALSE | FALSE |
| robust_up | BP | GO:0048701 | embryonic cranial skeleton morphogenesis | 1/1235 | 24/10880 | 0.944697185857161 | 0.999997914989212 | 0.999997914989212 | IRX5 | 1 | FALSE | FALSE |
| robust_up | BP | GO:0060055 | angiogenesis involved in wound healing | 1/1235 | 24/10880 | 0.944697185857161 | 0.999997914989212 | 0.999997914989212 | SMOC2 | 1 | FALSE | FALSE |
| robust_up | BP | GO:0071108 | protein K48-linked deubiquitination | 1/1235 | 24/10880 | 0.944697185857161 | 0.999997914989212 | 0.999997914989212 | USP20 | 1 | FALSE | FALSE |
| robust_up | BP | GO:0071480 | cellular response to gamma radiation | 1/1235 | 24/10880 | 0.944697185857161 | 0.999997914989212 | 0.999997914989212 | GTF2H5 | 1 | FALSE | FALSE |
| robust_up | BP | GO:0072530 | purine-containing compound transmembrane transport | 1/1235 | 24/10880 | 0.944697185857161 | 0.999997914989212 | 0.999997914989212 | SLC25A16 | 1 | FALSE | FALSE |
| robust_up | BP | GO:0072539 | T-helper 17 cell differentiation | 1/1235 | 24/10880 | 0.944697185857161 | 0.999997914989212 | 0.999997914989212 | LGALS1 | 1 | FALSE | FALSE |
| robust_up | BP | GO:0090382 | phagosome maturation | 1/1235 | 24/10880 | 0.944697185857161 | 0.999997914989212 | 0.999997914989212 | VIPAS39 | 1 | FALSE | FALSE |
| robust_up | BP | GO:0098698 | postsynaptic specialization assembly | 1/1235 | 24/10880 | 0.944697185857161 | 0.999997914989212 | 0.999997914989212 | IL1RAP | 1 | FALSE | FALSE |
| robust_up | BP | GO:1900227 | positive regulation of NLRP3 inflammasome complex as | 1/1235 | 24/10880 | 0.944697185857161 | 0.999997914989212 | 0.999997914989212 | ATAT1 | 1 | FALSE | FALSE |
| robust_up | BP | GO:2000515 | negative regulation of CD4-positive, alpha-beta T cell act | 1/1235 | 24/10880 | 0.944697185857161 | 0.999997914989212 | 0.999997914989212 | LGALS1 | 1 | FALSE | FALSE |
| robust_up | BP | GO:2000516 | positive regulation of CD4-positive, alpha-beta T cell acti | 1/1235 | 24/10880 | 0.944697185857161 | 0.999997914989212 | 0.999997914989212 | SHB | 1 | FALSE | FALSE |
| robust_up | BP | GO:2000629 | negative regulation of miRNA metabolic process | 1/1235 | 24/10880 | 0.944697185857161 | 0.999997914989212 | 0.999997914989212 | ESR1 | 1 | FALSE | FALSE |
| robust_up | BP | GO:0072001 | renal system development | 20/1235 | 238/10880 | 0.944715573632886 | 0.999997914989212 | 0.999997914989212 | ODC1/BAX/MYOCD/EXT1/TTC8/MME/MAGED1/PRDM1/ | 20 | FALSE | FALSE |
| robust_up | BP | GO:0000184 | nuclear-transcribed mRNA catabolic process, nonsense- | 2/1235 | 39/10880 | 0.945725874949825 | 0.999997914989212 | 0.999997914989212 | SMG9/DCP2 | 2 | FALSE | FALSE |
| robust_up | BP | GO:0010824 | regulation of centrosome duplication | 2/1235 | 39/10880 | 0.945725874949825 | 0.999997914989212 | 0.999997914989212 | PLK2/PPP1R35 | 2 | FALSE | FALSE |
| robust_up | BP | GO:0016242 | negative regulation of macroautophagy | 2/1235 | 39/10880 | 0.945725874949825 | 0.999997914989212 | 0.999997914989212 | USP30/RBX1 | 2 | FALSE | FALSE |
| robust_up | BP | GO:0071168 | protein localization to chromatin | 2/1235 | 39/10880 | 0.945725874949825 | 0.999997914989212 | 0.999997914989212 | VRK1/ESR1 | 2 | FALSE | FALSE |

| set | ONTOLOGY | ID | Description | GeneRatio | BgRatio | pvalue | p.adjust | qvalue | geneID | Count | contains_NPPA | contains_NPPB |
|---|---|---|---|---|---|---|---|---|---|---|---|---|
| robust_up | BP | GO:1905517 | macrophage migration | 2/1235 | 39/10880 | 0.945725874949825 | 0.999997914989212 | 0.999997914989212 | IL34/MDK | 2 | FALSE | FALSE |
| robust_up | BP | GO:0002429 | immune response-activating cell surface receptor signal | 18/1235 | 218/10880 | 0.946186907248439 | 0.999997914989212 | 0.999997914989212 | BAX/THY1/KLHL6/GBP1/INPP5D/FYB1/PTPRC/OAS1/PA | 18 | FALSE | FALSE |
| robust_up | BP | GO:0010232 | vascular transport | 4/1235 | 65/10880 | 0.94685624880577 | 0.999997914989212 | 0.999997914989212 | SLC6A13/ABCG2/ATP2A3/SLCO2B1 | 4 | FALSE | FALSE |
| robust_up | BP | GO:0035924 | cellular response to vascular endothelial growth factor s | 4/1235 | 65/10880 | 0.94685624880577 | 0.999997914989212 | 0.999997914989212 | HSPB1/SMOC2/TSPAN32/VEGFC | 4 | FALSE | FALSE |
| robust_up | BP | GO:0150104 | transport across blood-brain barrier | 4/1235 | 65/10880 | 0.94685624880577 | 0.999997914989212 | 0.999997914989212 | SLC6A13/ABCG2/ATP2A3/SLCO2B1 | 4 | FALSE | FALSE |
| robust_up | BP | GO:1902903 | regulation of supramolecular fiber organization | 27/1235 | 310/10880 | 0.94701723449553 | 0.999997914989212 | 0.999997914989212 | SEMA5A/APOA1/FHOD3/TTC8/WASH6P/PFDN4/SLAIN1/ | 27 | FALSE | FALSE |
| robust_up | BP | GO:0007517 | muscle organ development | 23/1235 | 270/10880 | 0.947939222331834 | 0.999997914989212 | 0.999997914989212 | HDAC9/GPCPD1/MYOCD/MYL2/CTF1/TNNI3/TNNI1/EID | 23 | FALSE | FALSE |
| robust_up | BP | GO:0006898 | receptor-mediated endocytosis | 16/1235 | 198/10880 | 0.948220860492234 | 0.999997914989212 | 0.999997914989212 | NCDN/UNC119/CLTCL1/SORL1/BICD1/ITGA4/APLN/SFR | 16 | FALSE | FALSE |
| robust_up | BP | GO:0051047 | positive regulation of secretion | 16/1235 | 198/10880 | 0.948220860492234 | 0.999997914989212 | 0.999997914989212 | SCAMP5/CADPS/VSNL1/DYNLL1/NR0B2/ADAM8/APLN/A | 16 | FALSE | FALSE |
| robust_up | BP | GO:0007009 | plasma membrane organization | 9/1235 | 123/10880 | 0.948246406904414 | 0.999997914989212 | 0.999997914989212 | PTPRC/BIN2/SOD1/CLU/HDAC3/CASP1/ARV1/BIN1/SERI | 9 | FALSE | FALSE |
| robust_up | BP | GO:0071248 | cellular response to metal ion | 9/1235 | 123/10880 | 0.948246406904414 | 0.999997914989212 | 0.999997914989212 | SUMO1/DLG2/SOD1/B2M/MEF2C/LGMN/ADCY7/CCNB1 | 9 | FALSE | FALSE |
| robust_up | BP | GO:1904375 | regulation of protein localization to cell periphery | 9/1235 | 123/10880 | 0.948246406904414 | 0.999997914989212 | 0.999997914989212 | CAMK2B/EPB41/GBP1/LYPLAL1/CACNA2D2/CNPY4/CAM | 9 | FALSE | FALSE |
| robust_up | BP | GO:1904062 | regulation of monoatomic cation transmembrane transp | 14/1235 | 177/10880 | 0.94833874475904 | 0.999997914989212 | 0.999997914989212 | BAX/NPPA/THY1/CXCL9/SUMO1/NOS1/RGS4/SLC30A1/[illegible] | 14 | TRUE | FALSE |
| robust_up | BP | GO:0032388 | positive regulation of intracellular transport | 8/1235 | 112/10880 | 0.948650486391962 | 0.999997914989212 | 0.999997914989212 | SORL1/DYNLL1/XPO4/OAZ2/HDAC3/KHDRBS1/SCP2/DM | 8 | FALSE | FALSE |
| robust_up | BP | GO:0002042 | cell migration involved in sprouting angiogenesis | 3/1235 | 53/10880 | 0.949192832353173 | 0.999997914989212 | 0.999997914989212 | HDAC9/CIB1/PLK2 | 3 | FALSE | FALSE |
| robust_up | BP | GO:0032507 | maintenance of protein location in cell | 3/1235 | 53/10880 | 0.949192832353173 | 0.999997914989212 | 0.999997914989212 | SORL1/HDAC3/CHCHD10 | 3 | FALSE | FALSE |
| robust_up | BP | GO:0035019 | somatic stem cell population maintenance | 3/1235 | 53/10880 | 0.949192832353173 | 0.999997914989212 | 0.999997914989212 | KIT/NKAP/MED30 | 3 | FALSE | FALSE |
| robust_up | BP | GO:0120193 | tight junction organization | 3/1235 | 53/10880 | 0.949192832353173 | 0.999997914989212 | 0.999997914989212 | EXT1/NPHP1/PATJ | 3 | FALSE | FALSE |
| robust_up | BP | GO:0009913 | epidermal cell differentiation | 7/1235 | 101/10880 | 0.949628058120953 | 0.999997914989212 | 0.999997914989212 | PIP5K1A/SFRP4/SOD1/TMEM79/SLITRK6/CYP26B1/ELM | 7 | FALSE | FALSE |
| robust_up | BP | GO:0010608 | post-transcriptional regulation of gene expression | 43/1235 | 470/10880 | 0.949976003615056 | 0.999997914989212 | 0.999997914989212 | ZCCHC17/HSPB1/RGS2/SEPSECS/IMPACT/TRUB1/APLP | 43 | FALSE | FALSE |
| robust_up | BP | GO:0030301 | cholesterol transport | 5/1235 | 78/10880 | 0.950561117589286 | 0.999997914989212 | 0.999997914989212 | APOA1/VPS52/CLU/ARV1/SCP2 | 5 | FALSE | FALSE |
| robust_up | BP | GO:0032456 | endocytic recycling | 5/1235 | 78/10880 | 0.950561117589286 | 0.999997914989212 | 0.999997914989212 | SORL1/VPS52/WASH6P/GGA3/STX16 | 5 | FALSE | FALSE |
| robust_up | BP | GO:0001655 | urogenital system development | 2/1235 | 40/10880 | 0.950876415470971 | 0.999997914989212 | 0.999997914989212 | ESR1/SRD5A1 | 2 | FALSE | FALSE |
| robust_up | BP | GO:0010634 | positive regulation of epithelial cell migration | 2/1235 | 40/10880 | 0.950876415470971 | 0.999997914989212 | 0.999997914989212 | ENPP2/ITGA2 | 2 | FALSE | FALSE |
| robust_up | BP | GO:0030838 | positive regulation of actin filament polymerization | 2/1235 | 40/10880 | 0.950876415470971 | 0.999997914989212 | 0.999997914989212 | EVL/BIN1 | 2 | FALSE | FALSE |
| robust_up | BP | GO:0042158 | lipoprotein biosynthetic process | 2/1235 | 40/10880 | 0.950876415470971 | 0.999997914989212 | 0.999997914989212 | APOA1/RABL3 | 2 | FALSE | FALSE |
| robust_up | BP | GO:0045454 | cell redox homeostasis | 2/1235 | 40/10880 | 0.950876415470971 | 0.999997914989212 | 0.999997914989212 | NOS1/PRDX3 | 2 | FALSE | FALSE |
| robust_up | BP | GO:0046324 | regulation of D-glucose import | 2/1235 | 40/10880 | 0.950876415470971 | 0.999997914989212 | 0.999997914989212 | CLTCL1/SLC25A27 | 2 | FALSE | FALSE |
| robust_up | BP | GO:0060412 | ventricular septum morphogenesis | 2/1235 | 40/10880 | 0.950876415470971 | 0.999997914989212 | 0.999997914989212 | FZD1/FZD2 | 2 | FALSE | FALSE |
| robust_up | BP | GO:0060675 | ureteric bud morphogenesis | 2/1235 | 40/10880 | 0.950876415470971 | 0.999997914989212 | 0.999997914989212 | MAGED1/FGF1 | 2 | FALSE | FALSE |
| robust_up | BP | GO:0090303 | positive regulation of wound healing | 2/1235 | 40/10880 | 0.950876415470971 | 0.999997914989212 | 0.999997914989212 | SMOC2/F3 | 2 | FALSE | FALSE |
| robust_up | BP | GO:1902808 | positive regulation of cell cycle G1/S phase transition | 2/1235 | 40/10880 | 0.950876415470971 | 0.999997914989212 | 0.999997914989212 | CCND1/CCND2 | 2 | FALSE | FALSE |
| robust_up | BP | GO:0002548 | monocyte chemotaxis | 1/1235 | 25/10880 | 0.950988543214052 | 0.999997914989212 | 0.999997914989212 | LGMN | 1 | FALSE | FALSE |
| robust_up | BP | GO:0005979 | regulation of glycogen biosynthetic process | 1/1235 | 25/10880 | 0.950988543214052 | 0.999997914989212 | 0.999997914989212 | PPP1R3C | 1 | FALSE | FALSE |
| robust_up | BP | GO:0010458 | exit from mitosis | 1/1235 | 25/10880 | 0.950988543214052 | 0.999997914989212 | 0.999997914989212 | CDC23 | 1 | FALSE | FALSE |
| robust_up | BP | GO:0010893 | positive regulation of steroid biosynthetic process | 1/1235 | 25/10880 | 0.950988543214052 | 0.999997914989212 | 0.999997914989212 | FGF1 | 1 | FALSE | FALSE |
| robust_up | BP | GO:0010962 | regulation of glucan biosynthetic process | 1/1235 | 25/10880 | 0.950988543214052 | 0.999997914989212 | 0.999997914989212 | PPP1R3C | 1 | FALSE | FALSE |
| robust_up | BP | GO:0016233 | telomere capping | 1/1235 | 25/10880 | 0.950988543214052 | 0.999997914989212 | 0.999997914989212 | HNRNPD | 1 | FALSE | FALSE |
| robust_up | BP | GO:0031579 | membrane raft organization | 1/1235 | 25/10880 | 0.950988543214052 | 0.999997914989212 | 0.999997914989212 | PTPRC | 1 | FALSE | FALSE |
| robust_up | BP | GO:0032411 | positive regulation of transporter activity | 1/1235 | 25/10880 | 0.950988543214052 | 0.999997914989212 | 0.999997914989212 | CACNB3 | 1 | FALSE | FALSE |
| robust_up | BP | GO:0032511 | late endosome to vacuole transport via multivesicular b | 1/1235 | 25/10880 | 0.950988543214052 | 0.999997914989212 | 0.999997914989212 | LEPROTL1 | 1 | FALSE | FALSE |
| robust_up | BP | GO:0032735 | positive regulation of interleukin-12 production | 1/1235 | 25/10880 | 0.950988543214052 | 0.999997914989212 | 0.999997914989212 | MDK | 1 | FALSE | FALSE |
| robust_up | BP | GO:0035025 | positive regulation of Rho protein signal transduction | 1/1235 | 25/10880 | 0.950988543214052 | 0.999997914989212 | 0.999997914989212 | APOA1 | 1 | FALSE | FALSE |
| robust_up | BP | GO:0035994 | response to muscle stretch | 1/1235 | 25/10880 | 0.950988543214052 | 0.999997914989212 | 0.999997914989212 | NPPA | 1 | TRUE | FALSE |
| robust_up | BP | GO:0048634 | regulation of muscle organ development | 1/1235 | 25/10880 | 0.950988543214052 | 0.999997914989212 | 0.999997914989212 | MEF2C | 1 | FALSE | FALSE |
| robust_up | BP | GO:0048668 | collateral sprouting | 1/1235 | 25/10880 | 0.950988543214052 | 0.999997914989212 | 0.999997914989212 | EPHA7 | 1 | FALSE | FALSE |
| robust_up | BP | GO:0051937 | catecholamine transport | 1/1235 | 25/10880 | 0.950988543214052 | 0.999997914989212 | 0.999997914989212 | SNCA | 1 | FALSE | FALSE |
| robust_up | BP | GO:0070741 | response to interleukin-6 | 1/1235 | 25/10880 | 0.950988543214052 | 0.999997914989212 | 0.999997914989212 | STAT4 | 1 | FALSE | FALSE |
| robust_up | BP | GO:0086019 | cell-cell signaling involved in cardiac conduction | 1/1235 | 25/10880 | 0.950988543214052 | 0.999997914989212 | 0.999997914989212 | KCNJ3 | 1 | FALSE | FALSE |
| robust_up | BP | GO:0090322 | regulation of superoxide metabolic process | 1/1235 | 25/10880 | 0.950988543214052 | 0.999997914989212 | 0.999997914989212 | SOD1 | 1 | FALSE | FALSE |
| robust_up | BP | GO:0099633 | protein localization to postsynaptic specialization memb | 1/1235 | 25/10880 | 0.950988543214052 | 0.999997914989212 | 0.999997914989212 | CACNA2D2 | 1 | FALSE | FALSE |
| robust_up | BP | GO:0099645 | neurotransmitter receptor localization to postsynaptic | 1/1235 | 25/10880 | 0.950988543214052 | 0.999997914989212 | 0.999997914989212 | CACNA2D2 | 1 | FALSE | FALSE |
| robust_up | BP | GO:0141087 | positive regulation of inflammasome-mediated signalin | 1/1235 | 25/10880 | 0.950988543214052 | 0.999997914989212 | 0.999997914989212 | ATAT1 | 1 | FALSE | FALSE |
| robust_up | BP | GO:1901861 | regulation of muscle tissue development | 1/1235 | 25/10880 | 0.950988543214052 | 0.999997914989212 | 0.999997914989212 | MEF2C | 1 | FALSE | FALSE |
| robust_up | BP | GO:1902473 | regulation of protein localization to synapse | 1/1235 | 25/10880 | 0.950988543214052 | 0.999997914989212 | 0.999997914989212 | CACNA2D2 | 1 | FALSE | FALSE |
| robust_up | BP | GO:1903725 | regulation of phospholipid metabolic process | 1/1235 | 25/10880 | 0.950988543214052 | 0.999997914989212 | 0.999997914989212 | SCP2 | 1 | FALSE | FALSE |
| robust_up | BP | GO:0009566 | fertilization | 6/1235 | 90/10880 | 0.951372349852 | 0.999997914989212 | 0.999997914989212 | BAX/WDR48/GNPDA1/MAEL/BBOF1/CCDC159 | 6 | FALSE | FALSE |
| robust_up | BP | GO:2000060 | positive regulation of ubiquitin-dependent protein catab | 6/1235 | 90/10880 | 0.951372349852 | 0.999997914989212 | 0.999997914989212 | SUMO1/RCHY1/CLU/PSMD10/RBX1/DNAJB2 | 6 | FALSE | FALSE |
| robust_up | BP | GO:0031047 | regulatory ncRNA-mediated gene silencing | 8/1235 | 113/10880 | 0.951826663549298 | 0.999997914989212 | 0.999997914989212 | TRUB1/AGO4/MIR34AHG/AGO1/CNOT3/SPOUT1/RBX1/ | 8 | FALSE | FALSE |
| robust_up | BP | GO:0045862 | positive regulation of proteolysis | 13/1235 | 168/10880 | 0.952629950261187 | 0.999997914989212 | 0.999997914989212 | HPN/ADAM8/SUMO1/RCHY1/OSBPL7/CLU/PSMD10/CD[illegible] | 13 | FALSE | FALSE |
| robust_up | BP | GO:0014074 | response to purine-containing compound | 7/1235 | 102/10880 | 0.952895988901456 | 0.999997914989212 | 0.999997914989212 | P2RX6/CIB2/SOD1/PENK/NT5E/SLC26A6/SRD5A1 | 7 | FALSE | FALSE |
| robust_up | BP | GO:0046718 | symbiont entry into host cell | 7/1235 | 102/10880 | 0.952895988901456 | 0.999997914989212 | 0.999997914989212 | TNFRSF4/KIAA0319L/TPCN1/ITGB6/CD74/ITGA2/LGALS1 | 7 | FALSE | FALSE |

| set | ONTOLOGY | ID | Description | GeneRatio | BgRatio | pvalue | p.adjust | qvalue | geneID | Count | contains_NPPA | contains_NPPB |
|---|---|---|---|---|---|---|---|---|---|---|---|---|
| robust_up | BP | GO:0051225 | spindle assembly | 7/1235 | 102/10880 | 0.952895988901456 | 0.999997914989212 | 0.999997914989212 | MZT1/SKA2/MAPRE3/HDAC3/WRAP73/CEP192/CCSAP | 7 | FALSE | FALSE |
| robust_up | BP | GO:0099173 | postsynapse organization | 14/1235 | 179/10880 | 0.9534490457361 | 0.999997914989212 | 0.999997914989212 | FRRS1L/CAMK2B/COLQ/IL1RAP/MAPRE3/SLC30A1/KIF1 | 14 | FALSE | FALSE |
| robust_up | BP | GO:0002028 | regulation of sodium ion transport | 3/1235 | 54/10880 | 0.953501585031053 | 0.999997914989212 | 0.999997914989212 | SCN2B/NOS1/FXYD1 | 3 | FALSE | FALSE |
| robust_up | BP | GO:0010632 | regulation of epithelial cell migration | 3/1235 | 54/10880 | 0.953501585031053 | 0.999997914989212 | 0.999997914989212 | EVL/ENPP2/ITGA2 | 3 | FALSE | FALSE |
| robust_up | BP | GO:0034605 | cellular response to heat | 3/1235 | 54/10880 | 0.953501585031053 | 0.999997914989212 | 0.999997914989212 | SUMO1/PDCD6/FGF1 | 3 | FALSE | FALSE |
| robust_up | BP | GO:0042255 | ribosome assembly | 3/1235 | 54/10880 | 0.953501585031053 | 0.999997914989212 | 0.999997914989212 | RPS27L/C1QBP/MRM2 | 3 | FALSE | FALSE |
| robust_up | BP | GO:0070373 | negative regulation of ERK1 and ERK2 cascade | 3/1235 | 54/10880 | 0.953501585031053 | 0.999997914989212 | 0.999997914989212 | GBP1/PTPRC/PIN1 | 3 | FALSE | FALSE |
| robust_up | BP | GO:0141084 | inflammasome-mediated signaling pathway | 3/1235 | 54/10880 | 0.953501585031053 | 0.999997914989212 | 0.999997914989212 | ATAT1/KCNK13/CARD8 | 3 | FALSE | FALSE |
| robust_up | BP | GO:0008645 | hexose transmembrane transport | 5/1235 | 79/10880 | 0.954151123542446 | 0.999997914989212 | 0.999997914989212 | CLTCL1/SLC25A27/SLC2A11/SESN2/SLC50A1 | 5 | FALSE | FALSE |
| robust_up | BP | GO:1903312 | negative regulation of mRNA metabolic process | 5/1235 | 79/10880 | 0.954151123542446 | 0.999997914989212 | 0.999997914989212 | HNRNPD/C1QBP/RBM10/TRAF2/ANGEL2 | 5 | FALSE | FALSE |
| robust_up | BP | GO:0033157 | regulation of intracellular protein transport | 9/1235 | 125/10880 | 0.954223569125399 | 0.999997914989212 | 0.999997914989212 | MDFIC/SORL1/XPO4/PKIA/SUMO1/OAZ2/SIRT7/HDAC3 | 9 | FALSE | FALSE |
| robust_up | BP | GO:0046879 | hormone secretion | 15/1235 | 190/10880 | 0.954376482693538 | 0.999997914989212 | 0.999997914989212 | VSNL1/DYNLL1/NR0B2/PFKL/APLN/UQCC2/SIRT4/POMC | 15 | FALSE | FALSE |
| robust_up | BP | GO:0030522 | intracellular receptor signaling pathway | 30/1235 | 344/10880 | 0.954543511397542 | 0.999997914989212 | 0.999997914989212 | NLRX1/PCBP2/TRIM68/LYPLAL1/PRMT2/ATAT1/RNF170 | 30 | FALSE | FALSE |
| robust_up | BP | GO:0043010 | camera-type eye development | 19/1235 | 232/10880 | 0.95460816102485 | 0.999997914989212 | 0.999997914989212 | BAX/IRX5/BBS10/THY1/TTC8/PRDM1/LIMK2/TMEM23 | 19 | FALSE | FALSE |
| robust_up | BP | GO:1902414 | protein localization to cell junction | 6/1235 | 91/10880 | 0.954705262955729 | 0.999997914989212 | 0.999997914989212 | JAM3/HSPB1/CACNA2D2/DLG2/BSN/CGNL1 | 6 | FALSE | FALSE |
| robust_up | BP | GO:0002532 | production of molecular mediator involved in inflammat | 4/1235 | 67/10880 | 0.954794473074097 | 0.999997914989212 | 0.999997914989212 | CHID1/CUEDC2/PBXIP1/ADCY7 | 4 | FALSE | FALSE |
| robust_up | BP | GO:0035050 | embryonic heart tube development | 4/1235 | 67/10880 | 0.954794473074097 | 0.999997914989212 | 0.999997914989212 | CCDC40/HAND2/MEF2C/NPHP3 | 4 | FALSE | FALSE |
| robust_up | BP | GO:0140056 | organelle localization by membrane tethering | 4/1235 | 67/10880 | 0.954794473074097 | 0.999997914989212 | 0.999997914989212 | SNPH/STX16/SYTL2/PPFIA3 | 4 | FALSE | FALSE |
| robust_up | BP | GO:0009261 | ribonucleotide catabolic process | 8/1235 | 114/10880 | 0.954826730577265 | 0.999997914989212 | 0.999997914989212 | HPRT1/XPO4/PFKL/GAPDH/UCHL1/IER3/MFSD8/NT5E | 8 | FALSE | FALSE |
| robust_up | BP | GO:0015748 | organophosphate ester transport | 8/1235 | 114/10880 | 0.954826730577265 | 0.999997914989212 | 0.999997914989212 | PLEKHA8P1/APOA1/SLC37A1/SLC35A5/SCP2/SLC25A16/ | 8 | FALSE | FALSE |
| robust_up | BP | GO:0071456 | cellular response to hypoxia | 8/1235 | 114/10880 | 0.954826730577265 | 0.999997914989212 | 0.999997914989212 | ADAM8/SIRT4/NOL3/INHBA/PIN1/BBC3/MDM4/CCNB1 | 8 | FALSE | FALSE |
| robust_up | BP | GO:0006397 | mRNA processing | 39/1235 | 434/10880 | 0.955342767696971 | 0.999997914989212 | 0.999997914989212 | TTF2/SCAF11/TRUB1/PABPN1/PPIE/SNRPB2/LSM7/SF3 | 39 | FALSE | FALSE |
| robust_up | BP | GO:0006826 | iron ion transport | 2/1235 | 41/10880 | 0.955558149105814 | 0.999997914989212 | 0.999997914989212 | B2M/FLVCR1 | 2 | FALSE | FALSE |
| robust_up | BP | GO:0021795 | cerebral cortex cell migration | 2/1235 | 41/10880 | 0.955558149105814 | 0.999997914989212 | 0.999997914989212 | CCDC141/MBOAT7 | 2 | FALSE | FALSE |
| robust_up | BP | GO:0051403 | stress-activated MAPK cascade | 2/1235 | 41/10880 | 0.955558149105814 | 0.999997914989212 | 0.999997914989212 | MID1/NOD1 | 2 | FALSE | FALSE |
| robust_up | BP | GO:0072171 | mesonephric tubule morphogenesis | 2/1235 | 41/10880 | 0.955558149105814 | 0.999997914989212 | 0.999997914989212 | MAGED1/FGF1 | 2 | FALSE | FALSE |
| robust_up | BP | GO:0072595 | maintenance of protein localization in organelle | 2/1235 | 41/10880 | 0.955558149105814 | 0.999997914989212 | 0.999997914989212 | HDAC3/CHCHD10 | 2 | FALSE | FALSE |
| robust_up | BP | GO:0097035 | regulation of membrane lipid distribution | 2/1235 | 41/10880 | 0.955558149105814 | 0.999997914989212 | 0.999997914989212 | ARV1/SERINC5 | 2 | FALSE | FALSE |
| robust_up | BP | GO:1904888 | cranial skeletal system development | 2/1235 | 41/10880 | 0.955558149105814 | 0.999997914989212 | 0.999997914989212 | EXT1/IRX5 | 2 | FALSE | FALSE |
| robust_up | BP | GO:0006007 | glucose catabolic process | 1/1235 | 26/10880 | 0.956564696980118 | 0.999997914989212 | 0.999997914989212 | PFKL | 1 | FALSE | FALSE |
| robust_up | BP | GO:0007431 | salivary gland development | 1/1235 | 26/10880 | 0.956564696980118 | 0.999997914989212 | 0.999997914989212 | CLCN2 | 1 | FALSE | FALSE |
| robust_up | BP | GO:0021801 | cerebral cortex radial glia-guided migration | 1/1235 | 26/10880 | 0.956564696980118 | 0.999997914989212 | 0.999997914989212 | MBOAT7 | 1 | FALSE | FALSE |
| robust_up | BP | GO:0022030 | telencephalon glial cell migration | 1/1235 | 26/10880 | 0.956564696980118 | 0.999997914989212 | 0.999997914989212 | MBOAT7 | 1 | FALSE | FALSE |
| robust_up | BP | GO:0045923 | positive regulation of fatty acid metabolic process | 1/1235 | 26/10880 | 0.956564696980118 | 0.999997914989212 | 0.999997914989212 | CD74 | 1 | FALSE | FALSE |
| robust_up | BP | GO:0046326 | positive regulation of D-glucose import | 1/1235 | 26/10880 | 0.956564696980118 | 0.999997914989212 | 0.999997914989212 | CLTCL1 | 1 | FALSE | FALSE |
| robust_up | BP | GO:0050685 | positive regulation of mRNA processing | 1/1235 | 26/10880 | 0.956564696980118 | 0.999997914989212 | 0.999997914989212 | CCNB1 | 1 | FALSE | FALSE |
| robust_up | BP | GO:0070536 | protein K63-linked deubiquitination | 1/1235 | 26/10880 | 0.956564696980118 | 0.999997914989212 | 0.999997914989212 | USP20 | 1 | FALSE | FALSE |
| robust_up | BP | GO:0098884 | postsynaptic neurotransmitter receptor internalization | 1/1235 | 26/10880 | 0.956564696980118 | 0.999997914989212 | 0.999997914989212 | NCDN | 1 | FALSE | FALSE |
| robust_up | BP | GO:0099590 | neurotransmitter receptor internalization | 1/1235 | 26/10880 | 0.956564696980118 | 0.999997914989212 | 0.999997914989212 | NCDN | 1 | FALSE | FALSE |
| robust_up | BP | GO:0140239 | postsynaptic endocytosis | 1/1235 | 26/10880 | 0.956564696980118 | 0.999997914989212 | 0.999997914989212 | NCDN | 1 | FALSE | FALSE |
| robust_up | BP | GO:2000352 | negative regulation of endothelial cell apoptotic process | 1/1235 | 26/10880 | 0.956564696980118 | 0.999997914989212 | 0.999997914989212 | SEMA5A | 1 | FALSE | FALSE |
| robust_up | BP | GO:0001935 | endothelial cell proliferation | 9/1235 | 126/10880 | 0.956975698239781 | 0.999997914989212 | 0.999997914989212 | SEMA5A/APOA1/ITGA4/APLN/PDCD6/MDK/F3/MEF2C/ | 9 | FALSE | FALSE |
| robust_up | BP | GO:0007030 | Golgi organization | 9/1235 | 126/10880 | 0.956975698239781 | 0.999997914989212 | 0.999997914989212 | VRK1/TMED4/TJAP1/COG6/ARL1/NSFL1C/RAB2B/COG7/ | 9 | FALSE | FALSE |
| robust_up | BP | GO:0050810 | regulation of steroid biosynthetic process | 3/1235 | 55/10880 | 0.957466863336033 | 0.999997914989212 | 0.999997914989212 | CLCN2/FGF1/NR3C1 | 3 | FALSE | FALSE |
| robust_up | BP | GO:1903053 | regulation of extracellular matrix organization | 3/1235 | 55/10880 | 0.957466863336033 | 0.999997914989212 | 0.999997914989212 | PRDM5/EFEMP2/FSCN1 | 3 | FALSE | FALSE |
| robust_up | BP | GO:0014020 | primary neural tube formation | 5/1235 | 80/10880 | 0.957501968601531 | 0.999997914989212 | 0.999997914989212 | PRKACB/MKS1/KDM2B/CTHRC1/SPECC1L | 5 | FALSE | FALSE |
| robust_up | BP | GO:0030048 | actin filament-based movement | 8/1235 | 115/10880 | 0.957658777892449 | 0.999997914989212 | 0.999997914989212 | SCN2B/TNNI3/SUMO1/NOS1/KCNJ3/EPDR1/BIN1/LIMCH | 8 | FALSE | FALSE |
| robust_up | BP | GO:0038061 | non-canonical NF-kappaB signal transduction | 6/1235 | 92/10880 | 0.9578302169719 | 0.999997914989212 | 0.999997914989212 | ZNF268/AGO1/NOL3/NDUFC2/TRAF2/NOD1 | 6 | FALSE | FALSE |
| robust_up | BP | GO:0061157 | mRNA destabilization | 6/1235 | 92/10880 | 0.9578302169719 | 0.999997914989212 | 0.999997914989212 | HNRNPD/CNOT3/RBX1/POLR2G/CPEB3/DCP2 | 6 | FALSE | FALSE |
| robust_up | BP | GO:0008015 | blood circulation | 33/1235 | 376/10880 | 0.957859549683679 | 0.999997914989212 | 0.999997914989212 | SCN2B/EXT1/RGS2/NPPA/IRX5/MYL2/BBS2/MME/TNNI3 | 33 | TRUE | FALSE |
| robust_up | BP | GO:0001558 | regulation of cell growth | 26/1235 | 306/10880 | 0.958737847288032 | 0.999997914989212 | 0.999997914989212 | SEMA5A/MYOCD/RGS2/NPPA/MYL2/DNPH1/CCDC85B/[illegible] | 26 | TRUE | FALSE |
| robust_up | BP | GO:0090174 | organelle membrane fusion | 7/1235 | 104/10880 | 0.958867186318853 | 0.999997914989212 | 0.999997914989212 | VIPAS39/KIAA0319L/VPS8/BNIP1/STX16/PIP4K2B/SNCA | 7 | FALSE | FALSE |
| robust_up | BP | GO:0006606 | protein import into nucleus | 11/1235 | 149/10880 | 0.959176089189949 | 0.999997914989212 | 0.999997914989212 | MDFIC/RANBP17/PKIA/SUMO1/SNUPN/HDAC3/AKIRIN | 11 | FALSE | FALSE |
| robust_up | BP | GO:0044772 | mitotic cell cycle phase transition | 29/1235 | 337/10880 | 0.959756402792492 | 0.999997914989212 | 0.999997914989212 | CCND1/BRSK1/RPS27L/PRMT2/PKIA/DACT1/MAD2L1/C | 29 | FALSE | FALSE |
| robust_up | BP | GO:0019229 | regulation of vasoconstriction | 2/1235 | 42/10880 | 0.959811036976348 | 0.999997914989212 | 0.999997914989212 | ITGA4/APLN | 2 | FALSE | FALSE |
| robust_up | BP | GO:1902743 | regulation of lamellipodium organization | 2/1235 | 42/10880 | 0.959811036976348 | 0.999997914989212 | 0.999997914989212 | FSCN1/ENPP2 | 2 | FALSE | FALSE |
| robust_up | BP | GO:0006066 | alcohol metabolic process | 20/1235 | 245/10880 | 0.959839317813911 | 0.999997914989212 | 0.999997914989212 | APOA1/FECH/NR0B2/CLCN2/NAPEPLD/PNPLA4/CYP11A | 20 | FALSE | FALSE |
| robust_up | BP | GO:0007044 | cell-substrate junction assembly | 6/1235 | 93/10880 | 0.960758302307813 | 0.999997914989212 | 0.999997914989212 | THY1/COL16A1/PIP5K1A/PHLDB2/ITGA2/LIMCH1 | 6 | FALSE | FALSE |
| robust_up | BP | GO:0072657 | protein localization to membrane | 31/1235 | 358/10880 | 0.961087472031294 | 0.999997914989212 | 0.999997914989212 | KIF13A/FRRS1L/SORL1/CAMK2B/COLQ/THY1/PEX19/BBS | 31 | FALSE | FALSE |
| robust_up | BP | GO:0009299 | mRNA transcription | 3/1235 | 56/10880 | 0.961113454146756 | 0.999997914989212 | 0.999997914989212 | TFCP2/HLTF/IFIH1 | 3 | FALSE | FALSE |
| robust_up | BP | GO:0072091 | regulation of stem cell proliferation | 3/1235 | 56/10880 | 0.961113454146756 | 0.999997914989212 | 0.999997914989212 | PTPRC/VEGFC/HMGB2 | 3 | FALSE | FALSE |
| robust_up | BP | GO:0001569 | branching involved in blood vessel morphogenesis | 1/1235 | 27/10880 | 0.961506893334416 | 0.999997914989212 | 0.999997914989212 | MDK | 1 | FALSE | FALSE |

| set | ONTOLOGY | ID | Description | GeneRatio | BgRatio | pvalue | p.adjust | qvalue | geneID | Count | contains_NPPA | contains_NPPB |
|---|---|---|---|---|---|---|---|---|---|---|---|---|
| robust_up | BP | GO:0001990 | regulation of systemic arterial blood pressure by hormo | 1/1235 | 27/10880 | 0.961506893334416 | 0.999997914989212 | 0.999997914989212 | MME | 1 | FALSE | FALSE |
| robust_up | BP | GO:0006516 | glycoprotein catabolic process | 1/1235 | 27/10880 | 0.961506893334416 | 0.999997914989212 | 0.999997914989212 | SGSH | 1 | FALSE | FALSE |
| robust_up | BP | GO:0018107 | peptidyl-threonine phosphorylation | 1/1235 | 27/10880 | 0.961506893334416 | 0.999997914989212 | 0.999997914989212 | CAMK2A | 1 | FALSE | FALSE |
| robust_up | BP | GO:0018210 | peptidyl-threonine modification | 1/1235 | 27/10880 | 0.961506893334416 | 0.999997914989212 | 0.999997914989212 | CAMK2A | 1 | FALSE | FALSE |
| robust_up | BP | GO:0030513 | positive regulation of BMP signaling pathway | 1/1235 | 27/10880 | 0.961506893334416 | 0.999997914989212 | 0.999997914989212 | ZNF423 | 1 | FALSE | FALSE |
| robust_up | BP | GO:0031076 | embryonic camera-type eye development | 1/1235 | 27/10880 | 0.961506893334416 | 0.999997914989212 | 0.999997914989212 | KDM2B | 1 | FALSE | FALSE |
| robust_up | BP | GO:0034315 | regulation of Arp2/3 complex-mediated actin nucleation | 1/1235 | 27/10880 | 0.961506893334416 | 0.999997914989212 | 0.999997914989212 | WASH6P | 1 | FALSE | FALSE |
| robust_up | BP | GO:0034694 | response to prostaglandin | 1/1235 | 27/10880 | 0.961506893334416 | 0.999997914989212 | 0.999997914989212 | GNRH1 | 1 | FALSE | FALSE |
| robust_up | BP | GO:0042554 | superoxide anion generation | 1/1235 | 27/10880 | 0.961506893334416 | 0.999997914989212 | 0.999997914989212 | SOD1 | 1 | FALSE | FALSE |
| robust_up | BP | GO:0050922 | negative regulation of chemotaxis | 1/1235 | 27/10880 | 0.961506893334416 | 0.999997914989212 | 0.999997914989212 | SEMA5A | 1 | FALSE | FALSE |
| robust_up | BP | GO:0070972 | protein localization to endoplasmic reticulum | 1/1235 | 27/10880 | 0.961506893334416 | 0.999997914989212 | 0.999997914989212 | GABARAPL2 | 1 | FALSE | FALSE |
| robust_up | BP | GO:0071604 | transforming growth factor beta production | 1/1235 | 27/10880 | 0.961506893334416 | 0.999997914989212 | 0.999997914989212 | ITGB6 | 1 | FALSE | FALSE |
| robust_up | BP | GO:0090169 | regulation of spindle assembly | 1/1235 | 27/10880 | 0.961506893334416 | 0.999997914989212 | 0.999997914989212 | CCSAP | 1 | FALSE | FALSE |
| robust_up | BP | GO:0098901 | regulation of cardiac muscle cell action potential | 1/1235 | 27/10880 | 0.961506893334416 | 0.999997914989212 | 0.999997914989212 | BIN1 | 1 | FALSE | FALSE |
| robust_up | BP | GO:0099010 | modification of postsynaptic structure | 1/1235 | 27/10880 | 0.961506893334416 | 0.999997914989212 | 0.999997914989212 | SARM1 | 1 | FALSE | FALSE |
| robust_up | BP | GO:1902683 | regulation of receptor localization to synapse | 1/1235 | 27/10880 | 0.961506893334416 | 0.999997914989212 | 0.999997914989212 | CACNA2D2 | 1 | FALSE | FALSE |
| robust_up | BP | GO:1903421 | regulation of synaptic vesicle recycling | 1/1235 | 27/10880 | 0.961506893334416 | 0.999997914989212 | 0.999997914989212 | SNCA | 1 | FALSE | FALSE |
| robust_up | BP | GO:0044409 | symbiont entry into host | 7/1235 | 105/10880 | 0.961588976055915 | 0.999997914989212 | 0.999997914989212 | TNFRSF4/KIAA0319L/TPCN1/ITGB6/CD74/ITGA2/LGALS1 | 7 | FALSE | FALSE |
| robust_up | BP | GO:0141193 | nuclear receptor-mediated signaling pathway | 12/1235 | 161/10880 | 0.961607553299877 | 0.999997914989212 | 0.999997914989212 | TRIM68/PRMT2/PMEPA1/TRIP4/ESR1/PAK1/PAQR7/CRY | 12 | FALSE | FALSE |
| robust_up | BP | GO:0007338 | single fertilization | 4/1235 | 69/10880 | 0.961626493908831 | 0.999997914989212 | 0.999997914989212 | WDR48/GNPDA1/BBOF1/CCDC159 | 4 | FALSE | FALSE |
| robust_up | BP | GO:0032526 | response to retinoic acid | 4/1235 | 69/10880 | 0.961626493908831 | 0.999997914989212 | 0.999997914989212 | GDAP1/HAND2/FZD7/CYP26B1 | 4 | FALSE | FALSE |
| robust_up | BP | GO:0086001 | cardiac muscle cell action potential | 4/1235 | 69/10880 | 0.961626493908831 | 0.999997914989212 | 0.999997914989212 | SCN2B/NOS1/KCNJ3/BIN1 | 4 | FALSE | FALSE |
| robust_up | BP | GO:0008544 | epidermis development | 14/1235 | 183/10880 | 0.96236068464379 | 0.999997914989212 | 0.999997914989212 | EXT1/EDA2R/PIP5K1A/SFRP4/COL7A1/STMN1/SOD1/H | 14 | FALSE | FALSE |
| robust_up | BP | GO:0010001 | glial cell differentiation | 14/1235 | 183/10880 | 0.96236068464379 | 0.999997914989212 | 0.999997914989212 | IL34/GFAP/TENM4/CLCN2/MDK/SOD1/ARSG/CLU/MFSD | 14 | FALSE | FALSE |
| robust_up | BP | GO:0098771 | inorganic ion homeostasis | 30/1235 | 349/10880 | 0.962727196235252 | 0.999997914989212 | 0.999997914989212 | BAX/EXT1/GRM1/SLC25A27/THY1/FECH/CXCL9/TNNI3/ | 30 | FALSE | FALSE |
| robust_up | BP | GO:0022612 | gland morphogenesis | 6/1235 | 94/10880 | 0.963500194364941 | 0.999997914989212 | 0.999997914989212 | BAX/HPN/ESR1/MDK/PTN/NR3C1 | 6 | FALSE | FALSE |
| robust_up | BP | GO:0051983 | regulation of chromosome segregation | 6/1235 | 94/10880 | 0.963500194364941 | 0.999997914989212 | 0.999997914989212 | PPP2R2A/MAD2L1/CDC23/SMARCE1/CCNB1/BRD7 | 6 | FALSE | FALSE |
| robust_up | BP | GO:1903038 | negative regulation of leukocyte cell-cell adhesion | 6/1235 | 94/10880 | 0.963500194364941 | 0.999997914989212 | 0.999997914989212 | SPN/TSPAN32/MDK/GNRH1/CD74/LGALS1 | 6 | FALSE | FALSE |
| robust_up | BP | GO:1903076 | regulation of protein localization to plasma membrane | 6/1235 | 94/10880 | 0.963500194364941 | 0.999997914989212 | 0.999997914989212 | CAMK2B/GBP1/LYPLAL1/CNPY4/CAMK2A/CIB1 | 6 | FALSE | FALSE |
| robust_up | BP | GO:0042542 | response to hydrogen peroxide | 5/1235 | 82/10880 | 0.963540838369863 | 0.999997914989212 | 0.999997914989212 | NPPA/CBX8/SOD1/PRDX3/BAK1 | 5 | TRUE | FALSE |
| robust_up | BP | GO:0006110 | regulation of glycolytic process | 2/1235 | 43/10880 | 0.963672017302688 | 0.999997914989212 | 0.999997914989212 | UCHL1/IER3 | 2 | FALSE | FALSE |
| robust_up | BP | GO:0030811 | regulation of nucleotide catabolic process | 2/1235 | 43/10880 | 0.963672017302688 | 0.999997914989212 | 0.999997914989212 | UCHL1/IER3 | 2 | FALSE | FALSE |
| robust_up | BP | GO:0033121 | regulation of purine nucleotide catabolic process | 2/1235 | 43/10880 | 0.963672017302688 | 0.999997914989212 | 0.999997914989212 | UCHL1/IER3 | 2 | FALSE | FALSE |
| robust_up | BP | GO:0043299 | leukocyte degranulation | 2/1235 | 43/10880 | 0.963672017302688 | 0.999997914989212 | 0.999997914989212 | PTGDS/KIT | 2 | FALSE | FALSE |
| robust_up | BP | GO:0045670 | regulation of osteoclast differentiation | 2/1235 | 43/10880 | 0.963672017302688 | 0.999997914989212 | 0.999997914989212 | INPP5D/LRRC17 | 2 | FALSE | FALSE |
| robust_up | BP | GO:0070050 | neuron cellular homeostasis | 2/1235 | 43/10880 | 0.963672017302688 | 0.999997914989212 | 0.999997914989212 | FGGY/DNAJB2 | 2 | FALSE | FALSE |
| robust_up | BP | GO:0007411 | axon guidance | 11/1235 | 151/10880 | 0.963691671883873 | 0.999997914989212 | 0.999997914989212 | SEMA5A/EXT1/TTC8/SEMA5B/UNC5B/EVL/ANOS1/EPH | 11 | FALSE | FALSE |
| robust_up | BP | GO:0022409 | positive regulation of cell-cell adhesion | 17/1235 | 216/10880 | 0.964309829250895 | 0.999997914989212 | 0.999997914989212 | THY1/SPN/ADAM8/ITGA4/PTPRC/MDK/B2M/CCDC88B/ | 17 | FALSE | FALSE |
| robust_up | BP | GO:0006879 | intracellular iron ion homeostasis | 3/1235 | 57/10880 | 0.96446467219985 | 0.999997914989212 | 0.999997914989212 | SOD1/B2M/FLVCR1 | 3 | FALSE | FALSE |
| robust_up | BP | GO:0032602 | chemokine production | 3/1235 | 57/10880 | 0.96446467219985 | 0.999997914989212 | 0.999997914989212 | OAS3/OAS1/CD74 | 3 | FALSE | FALSE |
| robust_up | BP | GO:0032642 | regulation of chemokine production | 3/1235 | 57/10880 | 0.96446467219985 | 0.999997914989212 | 0.999997914989212 | OAS3/OAS1/CD74 | 3 | FALSE | FALSE |
| robust_up | BP | GO:0051453 | regulation of intracellular pH | 3/1235 | 57/10880 | 0.96446467219985 | 0.999997914989212 | 0.999997914989212 | TMEM9/SLC9A5/SLC26A6 | 3 | FALSE | FALSE |
| robust_up | BP | GO:0043542 | endothelial cell migration | 15/1235 | 195/10880 | 0.964830467207545 | 0.999997914989212 | 0.999997914989212 | HDAC9/SEMA5A/HSPB1/APOA1/SMOC2/PDCD6/GADD4 | 15 | FALSE | FALSE |
| robust_up | BP | GO:0007423 | sensory organ development | 32/1235 | 371/10880 | 0.965348848420914 | 0.999997914989212 | 0.999997914989212 | BAX/IRX5/BBS10/SLC25A27/THY1/TTC8/HPN/BLOC1S | 32 | FALSE | FALSE |
| robust_up | BP | GO:0043484 | regulation of RNA splicing | 12/1235 | 163/10880 | 0.96575595407862 | 0.999997914989212 | 0.999997914989212 | CLK4/C1QBP/HNRNPH3/RBM10/RBM12B/KHDRBS1/RPS | 12 | FALSE | FALSE |
| robust_up | BP | GO:0097485 | neuron projection guidance | 11/1235 | 152/10880 | 0.965777928249871 | 0.999997914989212 | 0.999997914989212 | SEMA5A/EXT1/TTC8/SEMA5B/UNC5B/EVL/ANOS1/EPH | 11 | FALSE | FALSE |
| robust_up | BP | GO:0032801 | receptor catabolic process | 1/1235 | 28/10880 | 0.965887155633504 | 0.999997914989212 | 0.999997914989212 | LGMN | 1 | FALSE | FALSE |
| robust_up | BP | GO:0036010 | protein localization to endosome | 1/1235 | 28/10880 | 0.965887155633504 | 0.999997914989212 | 0.999997914989212 | SORL1 | 1 | FALSE | FALSE |
| robust_up | BP | GO:0042059 | negative regulation of epidermal growth factor receptor | 1/1235 | 28/10880 | 0.965887155633504 | 0.999997914989212 | 0.999997914989212 | NPPA | 1 | TRUE | FALSE |
| robust_up | BP | GO:0043045 | epigenetic programming of gene expression | 1/1235 | 28/10880 | 0.965887155633504 | 0.999997914989212 | 0.999997914989212 | DIRAS3 | 1 | FALSE | FALSE |
| robust_up | BP | GO:0046633 | alpha-beta T cell proliferation | 1/1235 | 28/10880 | 0.965887155633504 | 0.999997914989212 | 0.999997914989212 | PTPRC | 1 | FALSE | FALSE |
| robust_up | BP | GO:0051480 | regulation of cytosolic calcium ion concentration | 1/1235 | 28/10880 | 0.965887155633504 | 0.999997914989212 | 0.999997914989212 | GRM1 | 1 | FALSE | FALSE |
| robust_up | BP | GO:0051647 | nucleus localization | 1/1235 | 28/10880 | 0.965887155633504 | 0.999997914989212 | 0.999997914989212 | DOCK7 | 1 | FALSE | FALSE |
| robust_up | BP | GO:0071398 | cellular response to fatty acid | 1/1235 | 28/10880 | 0.965887155633504 | 0.999997914989212 | 0.999997914989212 | CCNB1 | 1 | FALSE | FALSE |
| robust_up | BP | GO:0140058 | neuron projection arborization | 1/1235 | 28/10880 | 0.965887155633504 | 0.999997914989212 | 0.999997914989212 | PTN | 1 | FALSE | FALSE |
| robust_up | BP | GO:0050779 | RNA destabilization | 6/1235 | 95/10880 | 0.966066151342732 | 0.999997914989212 | 0.999997914989212 | HNRNPD/CNOT3/RBX1/POLR2G/CPEB3/DCP2 | 6 | FALSE | FALSE |
| robust_up | BP | GO:1990830 | cellular response to leukemia inhibitory factor | 5/1235 | 83/10880 | 0.966254735139763 | 0.999997914989212 | 0.999997914989212 | PRDM5/PCOLCE2/EIF4A2/VEGFC/SPOCK2 | 5 | FALSE | FALSE |
| robust_up | BP | GO:0048667 | cell morphogenesis involved in neuron differentiation | 36/1235 | 412/10880 | 0.966461749034356 | 0.999997914989212 | 0.999997914989212 | SEMA5A/EXT1/CAMK2B/HPRT1/THY1/BRSK1/MAP6/TTC | 36 | FALSE | FALSE |
| robust_up | BP | GO:0043604 | amide biosynthetic process | 9/1235 | 130/10880 | 0.966565472057932 | 0.999997914989212 | 0.999997914989212 | HSD17B12/PPCS/ACSL6/B4GALNT1/DLD/SIRT4/CASP1/C | 9 | FALSE | FALSE |
| robust_up | BP | GO:0009914 | hormone transport | 15/1235 | 196/10880 | 0.966646949607021 | 0.999997914989212 | 0.999997914989212 | VSNL1/DYNLL1/NR0B2/PFKL/APLN/UQCC2/SIRT4/POMC | 15 | FALSE | FALSE |
| robust_up | BP | GO:0061448 | connective tissue development | 16/1235 | 207/10880 | 0.967162157540831 | 0.999997914989212 | 0.999997914989212 | SORL1/EXT1/ARRDC3/BBS2/NMNAT1/DYRK1B/MDK/TG[illegible] | 16 | FALSE | FALSE |
| robust_up | BP | GO:0009880 | embryonic pattern specification | 2/1235 | 44/10880 | 0.967175176161732 | 0.999997914989212 | 0.999997914989212 | CXXC4/DISP1 | 2 | FALSE | FALSE |

| set | ONTOLOGY | ID | Description | GeneRatio | BgRatio | pvalue | p.adjust | qvalue | geneID | Count | contains_NPPA | contains_NPPB |
|---|---|---|---|---|---|---|---|---|---|---|---|---|
| robust_up | BP | GO:0031098 | stress-activated protein kinase signaling cascade | 2/1235 | 44/10880 | 0.967175176161732 | 0.999997914989212 | 0.999997914989212 | MID1/NOD1 | 2 | FALSE | FALSE |
| robust_up | BP | GO:0031529 | ruffle organization | 2/1235 | 44/10880 | 0.967175176161732 | 0.999997914989212 | 0.999997914989212 | PIP5K1A/EVL | 2 | FALSE | FALSE |
| robust_up | BP | GO:0042149 | cellular response to glucose starvation | 2/1235 | 44/10880 | 0.967175176161732 | 0.999997914989212 | 0.999997914989212 | SESN2/CHKA | 2 | FALSE | FALSE |
| robust_up | BP | GO:0001570 | vasculogenesis | 4/1235 | 71/10880 | 0.967490226325187 | 0.999997914989212 | 0.999997914989212 | MYOCD/TNNI3/TBX5/PAXIP1 | 4 | FALSE | FALSE |
| robust_up | BP | GO:0005977 | glycogen metabolic process | 4/1235 | 71/10880 | 0.967490226325187 | 0.999997914989212 | 0.999997914989212 | PPP1R3C/ACADM/POMC/PCDH12 | 4 | FALSE | FALSE |
| robust_up | BP | GO:0150116 | regulation of cell-substrate junction organization | 4/1235 | 71/10880 | 0.967490226325187 | 0.999997914989212 | 0.999997914989212 | THY1/COL16A1/PHLDB2/LIMCH1 | 4 | FALSE | FALSE |
| robust_up | BP | GO:0009798 | axis specification | 3/1235 | 58/10880 | 0.967542406223843 | 0.999997914989212 | 0.999997914989212 | TTC8/CXXC4/WLS | 3 | FALSE | FALSE |
| robust_up | BP | GO:0016241 | regulation of macroautophagy | 13/1235 | 175/10880 | 0.967776017106314 | 0.999997914989212 | 0.999997914989212 | USP30/GAPDH/UCHL1/SESN2/CDK5RAP3/RBX1/OMA1/ | 13 | FALSE | FALSE |
| robust_up | BP | GO:0034284 | response to monosaccharide | 10/1235 | 142/10880 | 0.968059520989077 | 0.999997914989212 | 0.999997914989212 | VSNL1/DYNLL1/NR0B2/PFKL/SESN2/GPR27/SLC26A6/G | 10 | FALSE | FALSE |
| robust_up | BP | GO:0060562 | epithelial tube morphogenesis | 20/1235 | 250/10880 | 0.968307762596364 | 0.999997914989212 | 0.999997914989212 | PRKACB/EXT1/MAGED1/CCDC40/ITGAX/ESR1/PAK1/MD | 20 | FALSE | FALSE |
| robust_up | BP | GO:0071692 | protein localization to extracellular region | 20/1235 | 250/10880 | 0.968307762596364 | 0.999997914989212 | 0.999997914989212 | VSNL1/DYNLL1/NR0B2/ADAM8/NAGPA/NECAB3/PFKL/R | 20 | FALSE | FALSE |
| robust_up | BP | GO:0001838 | embryonic epithelial tube formation | 6/1235 | 96/10880 | 0.968466014386648 | 0.999997914989212 | 0.999997914989212 | PRKACB/MKS1/IRX3/KDM2B/CTHRC1/SPECC1L | 6 | FALSE | FALSE |
| robust_up | BP | GO:0048024 | regulation of mRNA splicing, via spliceosome | 6/1235 | 96/10880 | 0.968466014386648 | 0.999997914989212 | 0.999997914989212 | C1QBP/RBM10/KHDRBS1/SRRM4/RBM7/RBFOX1 | 6 | FALSE | FALSE |
| robust_up | BP | GO:0005976 | polysaccharide metabolic process | 5/1235 | 84/10880 | 0.968781221731799 | 0.999997914989212 | 0.999997914989212 | EXT1/PPP1R3C/ACADM/POMC/PCDH12 | 5 | FALSE | FALSE |
| robust_up | BP | GO:0048754 | branching morphogenesis of an epithelial tube | 7/1235 | 108/10880 | 0.968803736442711 | 0.999997914989212 | 0.999997914989212 | EXT1/MAGED1/ESR1/PAK1/MDK/MKS1/FGF1 | 7 | FALSE | FALSE |
| robust_up | BP | GO:0055088 | lipid homeostasis | 8/1235 | 120/10880 | 0.969565331754424 | 0.999997914989212 | 0.999997914989212 | HDAC9/APOA1/SLC25A27/PNPLA4/SESN2/GPAM/ITGB6 | 8 | FALSE | FALSE |
| robust_up | BP | GO:0001945 | lymph vessel development | 1/1235 | 29/10880 | 0.969769330605179 | 0.999997914989212 | 0.999997914989212 | VEGFC | 1 | FALSE | FALSE |
| robust_up | BP | GO:0007035 | vacuolar acidification | 1/1235 | 29/10880 | 0.969769330605179 | 0.999997914989212 | 0.999997914989212 | TMEM9 | 1 | FALSE | FALSE |
| robust_up | BP | GO:0009593 | detection of chemical stimulus | 1/1235 | 29/10880 | 0.969769330605179 | 0.999997914989212 | 0.999997914989212 | PLCB2 | 1 | FALSE | FALSE |
| robust_up | BP | GO:0010591 | regulation of lamellipodium assembly | 1/1235 | 29/10880 | 0.969769330605179 | 0.999997914989212 | 0.999997914989212 | FSCN1 | 1 | FALSE | FALSE |
| robust_up | BP | GO:0010874 | regulation of cholesterol efflux | 1/1235 | 29/10880 | 0.969769330605179 | 0.999997914989212 | 0.999997914989212 | APOA1 | 1 | FALSE | FALSE |
| robust_up | BP | GO:0014002 | astrocyte development | 1/1235 | 29/10880 | 0.969769330605179 | 0.999997914989212 | 0.999997914989212 | GFAP | 1 | FALSE | FALSE |
| robust_up | BP | GO:0019432 | triglyceride biosynthetic process | 1/1235 | 29/10880 | 0.969769330605179 | 0.999997914989212 | 0.999997914989212 | GPAM | 1 | FALSE | FALSE |
| robust_up | BP | GO:0030858 | positive regulation of epithelial cell differentiation | 1/1235 | 29/10880 | 0.969769330605179 | 0.999997914989212 | 0.999997914989212 | SFRP4 | 1 | FALSE | FALSE |
| robust_up | BP | GO:0031018 | endocrine pancreas development | 1/1235 | 29/10880 | 0.969769330605179 | 0.999997914989212 | 0.999997914989212 | BAK1 | 1 | FALSE | FALSE |
| robust_up | BP | GO:0035909 | aorta morphogenesis | 1/1235 | 29/10880 | 0.969769330605179 | 0.999997914989212 | 0.999997914989212 | EFEMP2 | 1 | FALSE | FALSE |
| robust_up | BP | GO:0045604 | regulation of epidermal cell differentiation | 1/1235 | 29/10880 | 0.969769330605179 | 0.999997914989212 | 0.999997914989212 | SFRP4 | 1 | FALSE | FALSE |
| robust_up | BP | GO:0045920 | negative regulation of exocytosis | 1/1235 | 29/10880 | 0.969769330605179 | 0.999997914989212 | 0.999997914989212 | SNCA | 1 | FALSE | FALSE |
| robust_up | BP | GO:0046636 | negative regulation of alpha-beta T cell activation | 1/1235 | 29/10880 | 0.969769330605179 | 0.999997914989212 | 0.999997914989212 | LGALS1 | 1 | FALSE | FALSE |
| robust_up | BP | GO:0051785 | positive regulation of nuclear division | 1/1235 | 29/10880 | 0.969769330605179 | 0.999997914989212 | 0.999997914989212 | CDC23 | 1 | FALSE | FALSE |
| robust_up | BP | GO:0060323 | head morphogenesis | 1/1235 | 29/10880 | 0.969769330605179 | 0.999997914989212 | 0.999997914989212 | FLVCR1 | 1 | FALSE | FALSE |
| robust_up | BP | GO:1904707 | positive regulation of vascular associated smooth muscle | 1/1235 | 29/10880 | 0.969769330605179 | 0.999997914989212 | 0.999997914989212 | PAK1 | 1 | FALSE | FALSE |
| robust_up | BP | GO:0016051 | carbohydrate biosynthetic process | 10/1235 | 143/10880 | 0.969980452215691 | 0.999997914989212 | 0.999997914989212 | EXT1/PPP1R3C/ACADM/CHST10/SLC25A11/SIRT7/SESN | 10 | FALSE | FALSE |
| robust_up | BP | GO:0044042 | glucan metabolic process | 4/1235 | 72/10880 | 0.970098295883794 | 0.999997914989212 | 0.999997914989212 | PPP1R3C/ACADM/POMC/PCDH12 | 4 | FALSE | FALSE |
| robust_up | BP | GO:0046889 | positive regulation of lipid biosynthetic process | 4/1235 | 72/10880 | 0.970098295883794 | 0.999997914989212 | 0.999997914989212 | FGF1/SIRT4/CCDC3/CD74 | 4 | FALSE | FALSE |
| robust_up | BP | GO:2000628 | regulation of miRNA metabolic process | 4/1235 | 72/10880 | 0.970098295883794 | 0.999997914989212 | 0.999997914989212 | MYOCD/APLN/ESR1/NR3C1 | 4 | FALSE | FALSE |
| robust_up | BP | GO:0009953 | dorsal/ventral pattern formation | 2/1235 | 45/10880 | 0.970351918457072 | 0.999997914989212 | 0.999997914989212 | CXXC4/DISP1 | 2 | FALSE | FALSE |
| robust_up | BP | GO:0030834 | regulation of actin filament depolymerization | 2/1235 | 45/10880 | 0.970351918457072 | 0.999997914989212 | 0.999997914989212 | SEMA5A/SPECC1L | 2 | FALSE | FALSE |
| robust_up | BP | GO:0042789 | mRNA transcription by RNA polymerase II | 2/1235 | 45/10880 | 0.970351918457072 | 0.999997914989212 | 0.999997914989212 | TFCP2/HLTF | 2 | FALSE | FALSE |
| robust_up | BP | GO:0048857 | neural nucleus development | 2/1235 | 45/10880 | 0.970351918457072 | 0.999997914989212 | 0.999997914989212 | DYNLL1/S100A1 | 2 | FALSE | FALSE |
| robust_up | BP | GO:0140467 | integrated stress response signaling | 2/1235 | 45/10880 | 0.970351918457072 | 0.999997914989212 | 0.999997914989212 | IMPACT/OMA1 | 2 | FALSE | FALSE |
| robust_up | BP | GO:1902459 | positive regulation of stem cell population maintenance | 2/1235 | 45/10880 | 0.970351918457072 | 0.999997914989212 | 0.999997914989212 | KDM2B/SMARCE1 | 2 | FALSE | FALSE |
| robust_up | BP | GO:0018105 | peptidyl-serine phosphorylation | 3/1235 | 59/10880 | 0.970367169963753 | 0.999997914989212 | 0.999997914989212 | BRSK1/TNNI3K/GADD45A | 3 | FALSE | FALSE |
| robust_up | BP | GO:0030216 | keratinocyte differentiation | 3/1235 | 59/10880 | 0.970367169963753 | 0.999997914989212 | 0.999997914989212 | PIP5K1A/TMEM79/CYP26B1 | 3 | FALSE | FALSE |
| robust_up | BP | GO:0030073 | insulin secretion | 9/1235 | 132/10880 | 0.970597619451418 | 0.999997914989212 | 0.999997914989212 | VSNL1/DYNLL1/NR0B2/PFKL/UQCC2/SIRT4/GPR27/PSM | 9 | FALSE | FALSE |
| robust_up | BP | GO:0030148 | sphingolipid biosynthetic process | 5/1235 | 85/10880 | 0.971131795025278 | 0.999997914989212 | 0.999997914989212 | B4GALNT1/ABCG2/B3GALNT1/CASP1/HACD4 | 5 | FALSE | FALSE |
| robust_up | BP | GO:0010810 | regulation of cell-substrate adhesion | 13/1235 | 177/10880 | 0.971225107047768 | 0.999997914989212 | 0.999997914989212 | HSD17B12/APOA1/THY1/COL16A1/GBP1/C1QBP/MDK/[illegible] | 13 | FALSE | FALSE |
| robust_up | BP | GO:0044403 | biological process involved in symbiotic interaction | 11/1235 | 155/10880 | 0.971408092171153 | 0.999997914989212 | 0.999997914989212 | GSDMB/TNFRSF4/GAPDH/IFIT1/KIAA0319L/POMC/TPCN | 11 | FALSE | FALSE |
| robust_up | BP | GO:0051170 | import into nucleus | 11/1235 | 155/10880 | 0.971408092171153 | 0.999997914989212 | 0.999997914989212 | MDFIC/RANBP17/PKIA/SUMO1/SNUPN/HDAC3/AKIRIN | 11 | FALSE | FALSE |
| robust_up | BP | GO:0042552 | myelination | 8/1235 | 121/10880 | 0.971545818109365 | 0.999997914989212 | 0.999997914989212 | JAM3/TYMP/TENM4/ITGAX/SOD1/CLU/PTN/SERINC5 | 8 | FALSE | FALSE |
| robust_up | BP | GO:0010506 | regulation of autophagy | 27/1235 | 325/10880 | 0.971647452614638 | 0.999997914989212 | 0.999997914989212 | HSPB1/STK38L/GFAP/USP30/TRIM22/GAPDH/UCHL1/O | 27 | FALSE | FALSE |
| robust_up | BP | GO:0021543 | pallium development | 9/1235 | 133/10880 | 0.972443748094597 | 0.999997914989212 | 0.999997914989212 | BAX/BBS2/ATAT1/CCDC141/MDK/AKIRIN2/UQCRQ/SRD | 9 | FALSE | FALSE |
| robust_up | BP | GO:0000380 | alternative mRNA splicing, via spliceosome | 4/1235 | 73/10880 | 0.972509792890466 | 0.999997914989212 | 0.999997914989212 | KHDRBS1/SRRM4/RBM7/RBFOX1 | 4 | FALSE | FALSE |
| robust_up | BP | GO:0002220 | innate immune response activating cell surface receptor | 4/1235 | 73/10880 | 0.972509792890466 | 0.999997914989212 | 0.999997914989212 | OAS1/PAK1/TRIL/KLRD1 | 4 | FALSE | FALSE |
| robust_up | BP | GO:0032273 | positive regulation of protein polymerization | 4/1235 | 73/10880 | 0.972509792890466 | 0.999997914989212 | 0.999997914989212 | SLAIN1/EVL/PAK1/BIN1 | 4 | FALSE | FALSE |
| robust_up | BP | GO:0061014 | positive regulation of mRNA catabolic process | 6/1235 | 98/10880 | 0.972804753164146 | 0.999997914989212 | 0.999997914989212 | HNRNPD/CNOT3/RBX1/POLR2G/CPEB3/DCP2 | 6 | FALSE | FALSE |
| robust_up | BP | GO:0072073 | kidney epithelium development | 6/1235 | 98/10880 | 0.972804753164146 | 0.999997914989212 | 0.999997914989212 | EXT1/MAGED1/IRX3/FGF1/EPHA7/MEF2C | 6 | FALSE | FALSE |
| robust_up | BP | GO:1901796 | regulation of signal transduction by p53 class mediator | 6/1235 | 98/10880 | 0.972804753164146 | 0.999997914989212 | 0.999997914989212 | ARMC10/PSMD10/CDK5RAP3/RBX1/CD74/ZNHIT1 | 6 | FALSE | FALSE |
| robust_up | BP | GO:0030100 | regulation of endocytosis | 18/1235 | 232/10880 | 0.972832683168414 | 0.999997914989212 | 0.999997914989212 | SCAMP5/NCDN/UNC119/APOA1/BICD1/PTPRC/APLN/SF | 18 | FALSE | FALSE |
| robust_up | BP | GO:0072659 | protein localization to plasma membrane | 18/1235 | 232/10880 | 0.972832683168414 | 0.999997914989212 | 0.999997914989212 | KIF13A/SORL1/CAMK2B/BBS2/TTC8/EFR3A/GBP1/LYPLA | 18 | FALSE | FALSE |
| robust_up | BP | GO:0099003 | vesicle-mediated transport in synapse | 14/1235 | 189/10880 | 0.972909178710331 | 0.999997914989212 | 0.999997914989212 | NCDN/CADPS/BRSK1/SNPH/EFR3A/AP3M2/MX2/MX1/B | 14 | FALSE | FALSE |
| robust_up | BP | GO:0018209 | peptidyl-serine modification | 3/1235 | 60/10880 | 0.972958156804834 | 0.999997914989212 | 0.999997914989212 | BRSK1/TNNI3K/GADD45A | 3 | FALSE | FALSE |

| set | ONTOLOGY | ID | Description | GeneRatio | BgRatio | pvalue | p.adjust | qvalue | geneID | Count | contains_NPPA | contains_NPPB |
|---|---|---|---|---|---|---|---|---|---|---|---|---|
| robust_up | BP | GO:0021510 | spinal cord development | 3/1235 | 60/10880 | 0.972958156804834 | 0.999997914989212 | 0.999997914989212 | PLXDC1/IFT80/SRD5A1 | 3 | FALSE | FALSE |
| robust_up | BP | GO:0030641 | regulation of cellular pH | 3/1235 | 60/10880 | 0.972958156804834 | 0.999997914989212 | 0.999997914989212 | TMEM9/SLC9A5/SLC26A6 | 3 | FALSE | FALSE |
| robust_up | BP | GO:0001778 | plasma membrane repair | 1/1235 | 30/10880 | 0.973210015952392 | 0.999997914989212 | 0.999997914989212 | CASP1 | 1 | FALSE | FALSE |
| robust_up | BP | GO:0001937 | negative regulation of endothelial cell proliferation | 1/1235 | 30/10880 | 0.973210015952392 | 0.999997914989212 | 0.999997914989212 | MEF2C | 1 | FALSE | FALSE |
| robust_up | BP | GO:0006099 | tricarboxylic acid cycle | 1/1235 | 30/10880 | 0.973210015952392 | 0.999997914989212 | 0.999997914989212 | DLD | 1 | FALSE | FALSE |
| robust_up | BP | GO:0009948 | anterior/posterior axis specification | 1/1235 | 30/10880 | 0.973210015952392 | 0.999997914989212 | 0.999997914989212 | WLS | 1 | FALSE | FALSE |
| robust_up | BP | GO:0044319 | wound healing, spreading of cells | 1/1235 | 30/10880 | 0.973210015952392 | 0.999997914989212 | 0.999997914989212 | PHLDB2 | 1 | FALSE | FALSE |
| robust_up | BP | GO:0045747 | positive regulation of Notch signaling pathway | 1/1235 | 30/10880 | 0.973210015952392 | 0.999997914989212 | 0.999997914989212 | KIT | 1 | FALSE | FALSE |
| robust_up | BP | GO:0048546 | digestive tract morphogenesis | 1/1235 | 30/10880 | 0.973210015952392 | 0.999997914989212 | 0.999997914989212 | DACT1 | 1 | FALSE | FALSE |
| robust_up | BP | GO:0090505 | epiboly involved in wound healing | 1/1235 | 30/10880 | 0.973210015952392 | 0.999997914989212 | 0.999997914989212 | PHLDB2 | 1 | FALSE | FALSE |
| robust_up | BP | GO:0099022 | vesicle tethering | 1/1235 | 30/10880 | 0.973210015952392 | 0.999997914989212 | 0.999997914989212 | TRAPPC2 | 1 | FALSE | FALSE |
| robust_up | BP | GO:1904861 | excitatory synapse assembly | 1/1235 | 30/10880 | 0.973210015952392 | 0.999997914989212 | 0.999997914989212 | IL1RAP | 1 | FALSE | FALSE |
| robust_up | BP | GO:0010596 | negative regulation of endothelial cell migration | 2/1235 | 46/10880 | 0.97323113685367 | 0.999997914989212 | 0.999997914989212 | GADD45A/MEF2C | 2 | FALSE | FALSE |
| robust_up | BP | GO:0022029 | telencephalon cell migration | 2/1235 | 46/10880 | 0.97323113685367 | 0.999997914989212 | 0.999997914989212 | CCDC141/MBOAT7 | 2 | FALSE | FALSE |
| robust_up | BP | GO:0098927 | vesicle-mediated transport between endosomal compar | 2/1235 | 46/10880 | 0.97323113685367 | 0.999997914989212 | 0.999997914989212 | SORL1/WDR91 | 2 | FALSE | FALSE |
| robust_up | BP | GO:0120192 | tight junction assembly | 2/1235 | 46/10880 | 0.97323113685367 | 0.999997914989212 | 0.999997914989212 | NPHP1/PATJ | 2 | FALSE | FALSE |
| robust_up | BP | GO:1990868 | response to chemokine | 2/1235 | 46/10880 | 0.97323113685367 | 0.999997914989212 | 0.999997914989212 | CXCL9/CIB1 | 2 | FALSE | FALSE |
| robust_up | BP | GO:1990869 | cellular response to chemokine | 2/1235 | 46/10880 | 0.97323113685367 | 0.999997914989212 | 0.999997914989212 | CXCL9/CIB1 | 2 | FALSE | FALSE |
| robust_up | BP | GO:2000027 | regulation of animal organ morphogenesis | 2/1235 | 46/10880 | 0.97323113685367 | 0.999997914989212 | 0.999997914989212 | MAGED1/FGF1 | 2 | FALSE | FALSE |
| robust_up | BP | GO:2000514 | regulation of CD4-positive, alpha-beta T cell activation | 2/1235 | 46/10880 | 0.97323113685367 | 0.999997914989212 | 0.999997914989212 | SHB/LGALS1 | 2 | FALSE | FALSE |
| robust_up | BP | GO:0032368 | regulation of lipid transport | 5/1235 | 86/10880 | 0.973317391754365 | 0.999997914989212 | 0.999997914989212 | APOA1/POMC/CRY2/ARV1/SCP2 | 5 | FALSE | FALSE |
| robust_up | BP | GO:0090100 | positive regulation of transmembrane receptor protein s | 5/1235 | 86/10880 | 0.973317391754365 | 0.999997914989212 | 0.999997914989212 | MYOCD/ACVR2A/INHBA/MEN1/ZNF423 | 5 | FALSE | FALSE |
| robust_up | BP | GO:1905897 | regulation of response to endoplasmic reticulum stress | 5/1235 | 86/10880 | 0.973317391754365 | 0.999997914989212 | 0.999997914989212 | BAX/CLU/BAK1/BBC3/UBQLN2 | 5 | FALSE | FALSE |
| robust_up | BP | GO:0016482 | cytosolic transport | 8/1235 | 122/10880 | 0.97340818181643 | 0.999997914989212 | 0.999997914989212 | CLTCL1/SORL1/TBC1D17/VPS52/WASH6P/ARL1/KIF1A/S | 8 | FALSE | FALSE |
| robust_up | BP | GO:0036294 | cellular response to decreased oxygen levels | 8/1235 | 122/10880 | 0.97340818181643 | 0.999997914989212 | 0.999997914989212 | ADAM8/SIRT4/NOL3/INHBA/PIN1/BBC3/MDM4/CCNB1 | 8 | FALSE | FALSE |
| robust_up | BP | GO:0044089 | positive regulation of cellular component biogenesis | 34/1235 | 398/10880 | 0.973586121232486 | 0.999997914989212 | 0.999997914989212 | BAX/APOA1/FHOD3/THY1/CRBN/COL16A1/ISG15/ATAT1 | 34 | FALSE | FALSE |
| robust_up | BP | GO:0021700 | developmental maturation | 17/1235 | 222/10880 | 0.973761158233322 | 0.999997914989212 | 0.999997914989212 | EXT1/CAMK2B/IRX5/BLOC1S5/DLD/RAB24/SEZ6L/SHB/ | 17 | FALSE | FALSE |
| robust_up | BP | GO:0003013 | circulatory system process | 38/1235 | 439/10880 | 0.974294516194775 | 0.999997914989212 | 0.999997914989212 | SCN2B/EXT1/RGS2/NPPA/IRX5/MYL2/PPCS/BBS2/SLC6 | 38 | TRUE | FALSE |
| robust_up | BP | GO:0048568 | embryonic organ development | 23/1235 | 286/10880 | 0.974546602435133 | 0.999997914989212 | 0.999997914989212 | IRX5/HPN/BLOC1S5/PRDM1/VPS52/CCDC40/WDR48/M[illegible] | 23 | FALSE | FALSE |
| robust_up | BP | GO:0009306 | protein secretion | 19/1235 | 244/10880 | 0.974654339993466 | 0.999997914989212 | 0.999997914989212 | VSNL1/DYNLL1/NR0B2/ADAM8/NAGPA/NECAB3/PFKL/R | 19 | FALSE | FALSE |
| robust_up | BP | GO:1903037 | regulation of leukocyte cell-cell adhesion | 19/1235 | 244/10880 | 0.974654339993466 | 0.999997914989212 | 0.999997914989212 | THY1/SPN/ADAM8/ITGA4/PTPRC/TSPAN32/MDK/B2M/ | 19 | FALSE | FALSE |
| robust_up | BP | GO:0045834 | positive regulation of lipid metabolic process | 6/1235 | 99/10880 | 0.974761254852203 | 0.999997914989212 | 0.999997914989212 | APOA1/FGF1/SIRT4/CCDC3/SCP2/CD74 | 6 | FALSE | FALSE |
| robust_up | BP | GO:0034599 | cellular response to oxidative stress | 16/1235 | 212/10880 | 0.974781063732072 | 0.999997914989212 | 0.999997914989212 | PYCR2/NPPA/CBX8/RAD52/PEX12/SOD1/SESN2/PRDX3/ | 16 | TRUE | FALSE |
| robust_up | BP | GO:0043488 | regulation of mRNA stability | 10/1235 | 146/10880 | 0.975133510374535 | 0.999997914989212 | 0.999997914989212 | HNRNPD/AGO1/CNOT3/RBM10/RBX1/TRAF2/POLR2G/A | 10 | FALSE | FALSE |
| robust_up | BP | GO:0045216 | cell-cell junction organization | 10/1235 | 146/10880 | 0.975133510374535 | 0.999997914989212 | 0.999997914989212 | JAM3/EXT1/NPHP1/CDH24/IRX3/PLEKHA7/FSCN1/PATJ/ | 10 | FALSE | FALSE |
| robust_up | BP | GO:0007272 | ensheathment of neurons | 8/1235 | 123/10880 | 0.975158566158135 | 0.999997914989212 | 0.999997914989212 | JAM3/TYMP/TENM4/ITGAX/SOD1/CLU/PTN/SERINC5 | 8 | FALSE | FALSE |
| robust_up | BP | GO:0008366 | axon ensheathment | 8/1235 | 123/10880 | 0.975158566158135 | 0.999997914989212 | 0.999997914989212 | JAM3/TYMP/TENM4/ITGAX/SOD1/CLU/PTN/SERINC5 | 8 | FALSE | FALSE |
| robust_up | BP | GO:0051591 | response to cAMP | 3/1235 | 61/10880 | 0.975333296886957 | 0.999997914989212 | 0.999997914989212 | PENK/SLC26A6/SRD5A1 | 3 | FALSE | FALSE |
| robust_up | BP | GO:0001841 | neural tube formation | 5/1235 | 87/10880 | 0.975348400458457 | 0.999997914989212 | 0.999997914989212 | PRKACB/MKS1/KDM2B/CTHRC1/SPECC1L | 5 | FALSE | FALSE |
| robust_up | BP | GO:0002009 | morphogenesis of an epithelium | 30/1235 | 359/10880 | 0.975348936271455 | 0.999997914989212 | 0.999997914989212 | PRKACB/EXT1/BRSK1/TTC8/MAGED1/NPHP1/CCDC40/IT | 30 | FALSE | FALSE |
| robust_up | BP | GO:0007160 | cell-matrix adhesion | 14/1235 | 191/10880 | 0.975785088651143 | 0.999997914989212 | 0.999997914989212 | JAM3/THY1/COL16A1/PIP5K1A/ITGA4/ITGAX/EFEMP2/P | 14 | FALSE | FALSE |
| robust_up | BP | GO:0045947 | negative regulation of translational initiation | 2/1235 | 47/10880 | 0.975839376937324 | 0.999997914989212 | 0.999997914989212 | PRMT1/USP4 | 2 | FALSE | FALSE |
| robust_up | BP | GO:0046605 | regulation of centrosome cycle | 2/1235 | 47/10880 | 0.975839376937324 | 0.999997914989212 | 0.999997914989212 | PLK2/PPP1R35 | 2 | FALSE | FALSE |
| robust_up | BP | GO:0141188 | nucleic acid catabolic process | 25/1235 | 308/10880 | 0.975896382843057 | 0.999997914989212 | 0.999997914989212 | ZCCHC17/BAX/NMNAT1/LSM7/OAS2/AGO4/HNRNPD/S[illegible] | 25 | FALSE | FALSE |
| robust_up | BP | GO:0014808 | release of sequestered calcium ion into cytosol by sarco | 1/1235 | 31/10880 | 0.976259382800207 | 0.999997914989212 | 0.999997914989212 | NOL3 | 1 | FALSE | FALSE |
| robust_up | BP | GO:0030850 | prostate gland development | 1/1235 | 31/10880 | 0.976259382800207 | 0.999997914989212 | 0.999997914989212 | ESR1 | 1 | FALSE | FALSE |
| robust_up | BP | GO:0030857 | negative regulation of epithelial cell differentiation | 1/1235 | 31/10880 | 0.976259382800207 | 0.999997914989212 | 0.999997914989212 | CCND1 | 1 | FALSE | FALSE |
| robust_up | BP | GO:0036297 | interstrand cross-link repair | 1/1235 | 31/10880 | 0.976259382800207 | 0.999997914989212 | 0.999997914989212 | HMCES | 1 | FALSE | FALSE |
| robust_up | BP | GO:0043243 | positive regulation of protein-containing complex disas | 1/1235 | 31/10880 | 0.976259382800207 | 0.999997914989212 | 0.999997914989212 | SEMA5A | 1 | FALSE | FALSE |
| robust_up | BP | GO:0046578 | regulation of Ras protein signal transduction | 1/1235 | 31/10880 | 0.976259382800207 | 0.999997914989212 | 0.999997914989212 | RABL3 | 1 | FALSE | FALSE |
| robust_up | BP | GO:0060428 | lung epithelium development | 1/1235 | 31/10880 | 0.976259382800207 | 0.999997914989212 | 0.999997914989212 | RBBP9 | 1 | FALSE | FALSE |
| robust_up | BP | GO:0090504 | epiboly | 1/1235 | 31/10880 | 0.976259382800207 | 0.999997914989212 | 0.999997914989212 | PHLDB2 | 1 | FALSE | FALSE |
| robust_up | BP | GO:1903307 | positive regulation of regulated secretory pathway | 1/1235 | 31/10880 | 0.976259382800207 | 0.999997914989212 | 0.999997914989212 | SCAMP5 | 1 | FALSE | FALSE |
| robust_up | BP | GO:0030900 | forebrain development | 20/1235 | 256/10880 | 0.97636256319252 | 0.999997914989212 | 0.999997914989212 | SEMA5A/BAX/EXT1/HPRT1/DPCD/BBS2/TTC8/APLP1/A | 20 | FALSE | FALSE |
| robust_up | BP | GO:0016331 | morphogenesis of embryonic epithelium | 7/1235 | 112/10880 | 0.97650152517877 | 0.999997914989212 | 0.999997914989212 | PRKACB/MKS1/IRX3/VEGFC/KDM2B/CTHRC1/SPECC1L | 7 | FALSE | FALSE |
| robust_up | BP | GO:0006906 | vesicle fusion | 6/1235 | 100/10880 | 0.976586927191747 | 0.999997914989212 | 0.999997914989212 | VIPAS39/KIAA0319L/VPS8/STX16/PIP4K2B/SNCA | 6 | FALSE | FALSE |
| robust_up | BP | GO:0034620 | cellular response to unfolded protein | 6/1235 | 100/10880 | 0.976586927191747 | 0.999997914989212 | 0.999997914989212 | BAX/CCND1/CDK5RAP3/BAK1/TM7SF3/BBC3 | 6 | FALSE | FALSE |
| robust_up | BP | GO:0031503 | protein-containing complex localization | 4/1235 | 75/10880 | 0.976796143229131 | 0.999997914989212 | 0.999997914989212 | MZT1/CACNA2D2/AKIRIN2/EXOC3L1 | 4 | FALSE | FALSE |
| robust_up | BP | GO:0045814 | negative regulation of gene expression, epigenetic | 8/1235 | 124/10880 | 0.976802870766124 | 0.999997914989212 | 0.999997914989212 | HDAC9/SMYD5/SIRT7/HDAC3/MAEL/PHF19/MTA1/MIS1 | 8 | FALSE | FALSE |
| robust_up | BP | GO:0034655 | nucleobase-containing compound catabolic process | 40/1235 | 462/10880 | 0.977021980522796 | 0.999997914989212 | 0.999997914989212 | ZCCHC17/BAX/UNG/HPRT1/DNPH1/NMNAT1/LSM7/XP[illegible] | 40 | FALSE | FALSE |
| robust_up | BP | GO:0035592 | establishment of protein localization to extracellular reg | 19/1235 | 246/10880 | 0.977090420879394 | 0.999997914989212 | 0.999997914989212 | VSNL1/DYNLL1/NR0B2/ADAM8/NAGPA/NECAB3/PFKL/R | 19 | FALSE | FALSE |
| robust_up | BP | GO:0016049 | cell growth | 31/1235 | 371/10880 | 0.977132505042229 | 0.999997914989212 | 0.999997914989212 | SEMA5A/MYOCD/EXT1/RGS2/NPPA/IMPACT/MYL2/DNP | 31 | TRUE | FALSE |

| set | ONTOLOGY | ID | Description | GeneRatio | BgRatio | pvalue | p.adjust | qvalue | geneID | Count | contains_NPPA | contains_NPPB |
|---|---|---|---|---|---|---|---|---|---|---|---|---|
| robust_up | BP | GO:0040029 | epigenetic regulation of gene expression | 15/1235 | 203/10880 | 0.977193082618778 | 0.999997914989212 | 0.999997914989212 | HDAC9/MYOCD/SMYD5/SIRT7/HDAC3/HDAC11/MEN1/[illegible] | 15 | FALSE | FALSE |
| robust_up | BP | GO:0035821 | modulation of process of another organism | 5/1235 | 88/10880 | 0.977234675088309 | 0.999997914989212 | 0.999997914989212 | HPN/NAPEPLD/POMC/LY6E/CD74 | 5 | FALSE | FALSE |
| robust_up | BP | GO:0060840 | artery development | 5/1235 | 88/10880 | 0.977234675088309 | 0.999997914989212 | 0.999997914989212 | MYOCD/PRDM1/MDK/EFEMP2/HAND2 | 5 | FALSE | FALSE |
| robust_up | BP | GO:0009755 | hormone-mediated signaling pathway | 12/1235 | 170/10880 | 0.977304299642287 | 0.999997914989212 | 0.999997914989212 | TRIM68/PRMT2/PMEPA1/TRIP4/ESR1/PAK1/PAQR7/CRY | 12 | FALSE | FALSE |
| robust_up | BP | GO:0009746 | response to hexose | 9/1235 | 136/10880 | 0.97736745953713 | 0.999997914989212 | 0.999997914989212 | VSNL1/DYNLL1/NR0B2/PFKL/SESN2/GPR27/SLC26A6/G | 9 | FALSE | FALSE |
| robust_up | BP | GO:0017148 | negative regulation of translation | 9/1235 | 136/10880 | 0.97736745953713 | 0.999997914989212 | 0.999997914989212 | RGS2/AGO4/GAPDH/AGO1/SESN2/PRMT1/USP4/ZNF54[illegible] | 9 | FALSE | FALSE |
| robust_up | BP | GO:0002444 | myeloid leukocyte mediated immunity | 3/1235 | 62/10880 | 0.977509315764615 | 0.999997914989212 | 0.999997914989212 | POMC/PTGDS/KIT | 3 | FALSE | FALSE |
| robust_up | BP | GO:0045913 | positive regulation of carbohydrate metabolic process | 3/1235 | 62/10880 | 0.977509315764615 | 0.999997914989212 | 0.999997914989212 | SIRT7/UCHL1/SNCA | 3 | FALSE | FALSE |
| robust_up | BP | GO:1901184 | regulation of ERBB signaling pathway | 3/1235 | 62/10880 | 0.977509315764615 | 0.999997914989212 | 0.999997914989212 | NPPA/IFI6/LGMN | 3 | TRUE | FALSE |
| robust_up | BP | GO:0009267 | cellular response to starvation | 11/1235 | 159/10880 | 0.977614290355822 | 0.999997914989212 | 0.999997914989212 | IMPACT/GABARAPL2/PAK1/SESN2/PRMT1/RBX1/PIK3C2 | 11 | FALSE | FALSE |
| robust_up | BP | GO:0035966 | response to topologically incorrect protein | 11/1235 | 159/10880 | 0.977614290355822 | 0.999997914989212 | 0.999997914989212 | BAX/HSPB1/CCND1/CLU/CDK5RAP3/AKIRIN2/BAK1/TM7 | 11 | FALSE | FALSE |
| robust_up | BP | GO:0021885 | forebrain cell migration | 2/1235 | 48/10880 | 0.978200997279644 | 0.999997914989212 | 0.999997914989212 | CCDC141/MBOAT7 | 2 | FALSE | FALSE |
| robust_up | BP | GO:0033363 | secretory granule organization | 2/1235 | 48/10880 | 0.978200997279644 | 0.999997914989212 | 0.999997914989212 | KIAA0319L/HPS4 | 2 | FALSE | FALSE |
| robust_up | BP | GO:0031623 | receptor internalization | 6/1235 | 101/10880 | 0.978289592606745 | 0.999997914989212 | 0.999997914989212 | NCDN/APLN/SFRP4/ANKRD13D/UBQLN2/SNCA | 6 | FALSE | FALSE |
| robust_up | BP | GO:0010631 | epithelial cell migration | 4/1235 | 76/10880 | 0.978695625054767 | 0.999997914989212 | 0.999997914989212 | EVL/KIT/ENPP2/ITGA2 | 4 | FALSE | FALSE |
| robust_up | BP | GO:0061387 | regulation of extent of cell growth | 4/1235 | 76/10880 | 0.978695625054767 | 0.999997914989212 | 0.999997914989212 | SEMA5A/PAK1/EPHA7/SEMA6C | 4 | FALSE | FALSE |
| robust_up | BP | GO:0090132 | epithelium migration | 4/1235 | 76/10880 | 0.978695625054767 | 0.999997914989212 | 0.999997914989212 | EVL/KIT/ENPP2/ITGA2 | 4 | FALSE | FALSE |
| robust_up | BP | GO:0043487 | regulation of RNA stability | 11/1235 | 160/10880 | 0.97896112963088 | 0.999997914989212 | 0.999997914989212 | ZCCHC17/HNRNPD/AGO1/CNOT3/RBM10/RBX1/TRAF2/ | 11 | FALSE | FALSE |
| robust_up | BP | GO:0001953 | negative regulation of cell-matrix adhesion | 1/1235 | 32/10880 | 0.978961904898257 | 0.999997914989212 | 0.999997914989212 | PHLDB2 | 1 | FALSE | FALSE |
| robust_up | BP | GO:0030149 | sphingolipid catabolic process | 1/1235 | 32/10880 | 0.978961904898257 | 0.999997914989212 | 0.999997914989212 | ENPP2 | 1 | FALSE | FALSE |
| robust_up | BP | GO:0032885 | regulation of polysaccharide biosynthetic process | 1/1235 | 32/10880 | 0.978961904898257 | 0.999997914989212 | 0.999997914989212 | PPP1R3C | 1 | FALSE | FALSE |
| robust_up | BP | GO:0035633 | maintenance of blood-brain barrier | 1/1235 | 32/10880 | 0.978961904898257 | 0.999997914989212 | 0.999997914989212 | JAM3 | 1 | FALSE | FALSE |
| robust_up | BP | GO:0051125 | regulation of actin nucleation | 1/1235 | 32/10880 | 0.978961904898257 | 0.999997914989212 | 0.999997914989212 | WASH6P | 1 | FALSE | FALSE |
| robust_up | BP | GO:0071402 | cellular response to lipoprotein particle stimulus | 1/1235 | 32/10880 | 0.978961904898257 | 0.999997914989212 | 0.999997914989212 | APOA1 | 1 | FALSE | FALSE |
| robust_up | BP | GO:0072538 | T-helper 17 type immune response | 1/1235 | 32/10880 | 0.978961904898257 | 0.999997914989212 | 0.999997914989212 | LGALS1 | 1 | FALSE | FALSE |
| robust_up | BP | GO:1902235 | regulation of endoplasmic reticulum stress-induced intri | 1/1235 | 32/10880 | 0.978961904898257 | 0.999997914989212 | 0.999997914989212 | BBC3 | 1 | FALSE | FALSE |
| robust_up | BP | GO:1902410 | mitotic cytokinetic process | 1/1235 | 32/10880 | 0.978961904898257 | 0.999997914989212 | 0.999997914989212 | CNTROB | 1 | FALSE | FALSE |
| robust_up | BP | GO:1903514 | release of sequestered calcium ion into cytosol by endo | 1/1235 | 32/10880 | 0.978961904898257 | 0.999997914989212 | 0.999997914989212 | NOL3 | 1 | FALSE | FALSE |
| robust_up | BP | GO:0030968 | endoplasmic reticulum unfolded protein response | 5/1235 | 89/10880 | 0.978985549970206 | 0.999997914989212 | 0.999997914989212 | BAX/CCND1/CDK5RAP3/BAK1/BBC3 | 5 | FALSE | FALSE |
| robust_up | BP | GO:0051493 | regulation of cytoskeleton organization | 36/1235 | 424/10880 | 0.979037244436378 | 0.999997914989212 | 0.999997914989212 | JAM3/SEMA5A/APOA1/FHOD3/SKA2/MAP6/BICD1/TTC[illegible] | 36 | FALSE | FALSE |
| robust_up | BP | GO:0031667 | response to nutrient levels | 33/1235 | 394/10880 | 0.979471964565643 | 0.999997914989212 | 0.999997914989212 | BAX/PRKACB/SORL1/CCND1/IMPACT/BBS2/GABARAPL2/ | 33 | FALSE | FALSE |
| robust_up | BP | GO:0042632 | cholesterol homeostasis | 3/1235 | 63/10880 | 0.979501793812924 | 0.999997914989212 | 0.999997914989212 | HDAC9/APOA1/EPHX2 | 3 | FALSE | FALSE |
| robust_up | BP | GO:0019318 | hexose metabolic process | 14/1235 | 194/10880 | 0.97958529075844 | 0.999997914989212 | 0.999997914989212 | ACADM/PFKL/OAS1/MPI/SLC25A11/GAPDH/SIRT7/SESN | 14 | FALSE | FALSE |
| robust_up | BP | GO:0006364 | rRNA processing | 15/1235 | 205/10880 | 0.979596857629075 | 0.999997914989212 | 0.999997914989212 | C1D/METTL18/ZCCHC4/POP5/SIRT7/LYAR/PELP1/TFB1 | 15 | FALSE | FALSE |
| robust_up | BP | GO:0030168 | platelet activation | 6/1235 | 102/10880 | 0.979876692838325 | 0.999997914989212 | 0.999997914989212 | TSPAN9/HSPB1/DGKE/TSPAN32/BLOC1S4/FIBP | 6 | FALSE | FALSE |
| robust_up | BP | GO:0150115 | cell-substrate junction organization | 6/1235 | 102/10880 | 0.979876692838325 | 0.999997914989212 | 0.999997914989212 | THY1/COL16A1/PIP5K1A/PHLDB2/ITGA2/LIMCH1 | 6 | FALSE | FALSE |
| robust_up | BP | GO:0001763 | morphogenesis of a branching structure | 9/1235 | 138/10880 | 0.980187994879604 | 0.999997914989212 | 0.999997914989212 | EXT1/MAGED1/PRDM1/ESR1/PAK1/MDK/MKS1/FGF1/E | 9 | FALSE | FALSE |
| robust_up | BP | GO:0060538 | skeletal muscle organ development | 9/1235 | 138/10880 | 0.980187994879604 | 0.999997914989212 | 0.999997914989212 | HDAC9/GPCPD1/MYOCD/UQCC2/SRPK3/MYOM2/MEF2[illegible] | 9 | FALSE | FALSE |
| robust_up | BP | GO:0010761 | fibroblast migration | 2/1235 | 49/10880 | 0.980338323436903 | 0.999997914989212 | 0.999997914989212 | PIP5K1A/PAK1 | 2 | FALSE | FALSE |
| robust_up | BP | GO:0030042 | actin filament depolymerization | 2/1235 | 49/10880 | 0.980338323436903 | 0.999997914989212 | 0.999997914989212 | SEMA5A/SPECC1L | 2 | FALSE | FALSE |
| robust_up | BP | GO:0032370 | positive regulation of lipid transport | 2/1235 | 49/10880 | 0.980338323436903 | 0.999997914989212 | 0.999997914989212 | APOA1/SCP2 | 2 | FALSE | FALSE |
| robust_up | BP | GO:0022406 | membrane docking | 4/1235 | 77/10880 | 0.980447847979911 | 0.999997914989212 | 0.999997914989212 | SNPH/STX16/SYTL2/PPFIA3 | 4 | FALSE | FALSE |
| robust_up | BP | GO:1904659 | D-glucose transmembrane transport | 4/1235 | 77/10880 | 0.980447847979911 | 0.999997914989212 | 0.999997914989212 | CLTCL1/SLC25A27/SLC2A11/SESN2 | 4 | FALSE | FALSE |
| robust_up | BP | GO:0010717 | regulation of epithelial to mesenchymal transition | 5/1235 | 90/10880 | 0.980609855859512 | 0.999997914989212 | 0.999997914989212 | HPN/ADAM8/DACT3/MDK/TBX5 | 5 | FALSE | FALSE |
| robust_up | BP | GO:0051495 | positive regulation of cytoskeleton organization | 10/1235 | 150/10880 | 0.980753792071262 | 0.999997914989212 | 0.999997914989212 | SEMA5A/APOA1/FHOD3/SLAIN1/EVL/PFDN2/PAK1/PPP[illegible] | 10 | FALSE | FALSE |
| robust_up | BP | GO:0070372 | regulation of ERK1 and ERK2 cascade | 13/1235 | 184/10880 | 0.980839981307744 | 0.999997914989212 | 0.999997914989212 | MTURN/GBP1/PTPRC/FGF1/EPHA7/INHBA/HAND2/PIN1 | 13 | FALSE | FALSE |
| robust_up | BP | GO:0035148 | tube formation | 7/1235 | 115/10880 | 0.981081293716174 | 0.999997914989212 | 0.999997914989212 | PRKACB/MKS1/IRX3/KDM2B/SDCCAG8/CTHRC1/SPECC1 | 7 | FALSE | FALSE |
| robust_up | BP | GO:0001666 | response to hypoxia | 18/1235 | 239/10880 | 0.981103756412315 | 0.999997914989212 | 0.999997914989212 | MYOCD/NPPA/ADAM8/NOS1/PAK1/FUNDC1/SOD3/SIRT | 18 | TRUE | FALSE |
| robust_up | BP | GO:0030516 | regulation of axon extension | 3/1235 | 64/10880 | 0.981325225708774 | 0.999997914989212 | 0.999997914989212 | SEMA5A/PAK1/SEMA6C | 3 | FALSE | FALSE |
| robust_up | BP | GO:0055092 | sterol homeostasis | 3/1235 | 64/10880 | 0.981325225708774 | 0.999997914989212 | 0.999997914989212 | HDAC9/APOA1/EPHX2 | 3 | FALSE | FALSE |
| robust_up | BP | GO:0001952 | regulation of cell-matrix adhesion | 6/1235 | 103/10880 | 0.981355298982723 | 0.999997914989212 | 0.999997914989212 | THY1/COL16A1/EFEMP2/PHLDB2/CIB1/LIMCH1 | 6 | FALSE | FALSE |
| robust_up | BP | GO:0000462 | maturation of SSU-rRNA from tricistronic rRNA transcrip | 1/1235 | 33/10880 | 0.981357005142602 | 0.999997914989212 | 0.999997914989212 | GTF2H5 | 1 | FALSE | FALSE |
| robust_up | BP | GO:0003044 | regulation of systemic arterial blood pressure mediated | 1/1235 | 33/10880 | 0.981357005142602 | 0.999997914989212 | 0.999997914989212 | MME | 1 | FALSE | FALSE |
| robust_up | BP | GO:0003203 | endocardial cushion morphogenesis | 1/1235 | 33/10880 | 0.981357005142602 | 0.999997914989212 | 0.999997914989212 | MDM4 | 1 | FALSE | FALSE |
| robust_up | BP | GO:0010828 | positive regulation of D-glucose transmembrane transpo | 1/1235 | 33/10880 | 0.981357005142602 | 0.999997914989212 | 0.999997914989212 | CLTCL1 | 1 | FALSE | FALSE |
| robust_up | BP | GO:0032613 | interleukin-10 production | 1/1235 | 33/10880 | 0.981357005142602 | 0.999997914989212 | 0.999997914989212 | ISG15 | 1 | FALSE | FALSE |
| robust_up | BP | GO:0032653 | regulation of interleukin-10 production | 1/1235 | 33/10880 | 0.981357005142602 | 0.999997914989212 | 0.999997914989212 | ISG15 | 1 | FALSE | FALSE |
| robust_up | BP | GO:0038179 | neurotrophin signaling pathway | 1/1235 | 33/10880 | 0.981357005142602 | 0.999997914989212 | 0.999997914989212 | DOK5 | 1 | FALSE | FALSE |
| robust_up | BP | GO:0045332 | phospholipid translocation | 1/1235 | 33/10880 | 0.981357005142602 | 0.999997914989212 | 0.999997914989212 | SERINC5 | 1 | FALSE | FALSE |
| robust_up | BP | GO:0048384 | retinoic acid receptor signaling pathway | 1/1235 | 33/10880 | 0.981357005142602 | 0.999997914989212 | 0.999997914989212 | CYP26B1 | 1 | FALSE | FALSE |
| robust_up | BP | GO:0099563 | modification of synaptic structure | 1/1235 | 33/10880 | 0.981357005142602 | 0.999997914989212 | 0.999997914989212 | SARM1 | 1 | FALSE | FALSE |
| robust_up | BP | GO:1905953 | negative regulation of lipid localization | 1/1235 | 33/10880 | 0.981357005142602 | 0.999997914989212 | 0.999997914989212 | CRY2 | 1 | FALSE | FALSE |

| set | ONTOLOGY | ID | Description | GeneRatio | BgRatio | pvalue | p.adjust | qvalue | geneID | Count | contains_NPPA | contains_NPPB |
|---|---|---|---|---|---|---|---|---|---|---|---|---|
| robust_up | BP | GO:1990778 | protein localization to cell periphery | 22/1235 | 282/10880 | 0.981374003984756 | 0.999997914989212 | 0.999997914989212 | KIF13A/SORL1/CAMK2B/BBS2/TTC8/EPB41/EFR3A/GBP1 | 22 | FALSE | FALSE |
| robust_up | BP | GO:0007034 | vacuolar transport | 11/1235 | 162/10880 | 0.981435657631173 | 0.999997914989212 | 0.999997914989212 | KIF13A/SORL1/LEPROTL1/VPS52/NAGPA/VIPAS39/VPS8 | 11 | FALSE | FALSE |
| robust_up | BP | GO:0007596 | blood coagulation | 11/1235 | 162/10880 | 0.981435657631173 | 0.999997914989212 | 0.999997914989212 | TSPAN9/PAFAH2/HSPB1/DGKE/TSPAN32/F3/BLOC1S4/H | 11 | FALSE | FALSE |
| robust_up | BP | GO:0001501 | skeletal system development | 27/1235 | 335/10880 | 0.981843598833973 | 0.999997914989212 | 0.999997914989212 | EXT1/IRX5/TRAPPC2/BBS2/LRRC17/PTPRC/SFRP4/EXT | 27 | FALSE | FALSE |
| robust_up | BP | GO:0031669 | cellular response to nutrient levels | 17/1235 | 229/10880 | 0.981915500705081 | 0.999997914989212 | 0.999997914989212 | PRKACB/IMPACT/GABARAPL2/GDAP1/PAK1/SESN2/PEN | 17 | FALSE | FALSE |
| robust_up | BP | GO:0009100 | glycoprotein metabolic process | 21/1235 | 272/10880 | 0.981933022445518 | 0.999997914989212 | 0.999997914989212 | EXT1/DPM1/OST4/EOGT/NECAB3/CHST10/GAL3ST3/TU | 21 | FALSE | FALSE |
| robust_up | BP | GO:2000147 | positive regulation of cell motility | 37/1235 | 438/10880 | 0.982063502373253 | 0.999997914989212 | 0.999997914989212 | JAM3/HDAC9/SEMA5A/HSPB1/ZNF268/THY1/IL34/SPN/ | 37 | FALSE | FALSE |
| robust_up | BP | GO:0006801 | superoxide metabolic process | 2/1235 | 50/10880 | 0.982271795196995 | 0.999997914989212 | 0.999997914989212 | SOD1/SOD3 | 2 | FALSE | FALSE |
| robust_up | BP | GO:0033619 | membrane protein proteolysis | 2/1235 | 50/10880 | 0.982271795196995 | 0.999997914989212 | 0.999997914989212 | ADAM8/PARL | 2 | FALSE | FALSE |
| robust_up | BP | GO:1903078 | positive regulation of protein localization to plasma m | 2/1235 | 50/10880 | 0.982271795196995 | 0.999997914989212 | 0.999997914989212 | CNPY4/CIB1 | 2 | FALSE | FALSE |
| robust_up | BP | GO:0002040 | sprouting angiogenesis | 7/1235 | 116/10880 | 0.982413902990944 | 0.999997914989212 | 0.999997914989212 | HDAC9/SEMA5A/S100A1/FGF1/VEGFC/CIB1/PLK2 | 7 | FALSE | FALSE |
| robust_up | BP | GO:0034614 | cellular response to reactive oxygen species | 7/1235 | 116/10880 | 0.982413902990944 | 0.999997914989212 | 0.999997914989212 | NPPA/CBX8/PEX12/SOD1/PRDX3/SOD3/CAMKK2 | 7 | TRUE | FALSE |
| robust_up | BP | GO:0007519 | skeletal muscle tissue development | 8/1235 | 128/10880 | 0.982428943492897 | 0.999997914989212 | 0.999997914989212 | HDAC9/GPCPD1/MYOCD/UQCC2/SRPK3/MYOM2/MEF2[illegible] | 8 | FALSE | FALSE |
| robust_up | BP | GO:0050817 | coagulation | 11/1235 | 163/10880 | 0.982570373019844 | 0.999997914989212 | 0.999997914989212 | TSPAN9/PAFAH2/HSPB1/DGKE/TSPAN32/F3/BLOC1S4/H | 11 | FALSE | FALSE |
| robust_up | BP | GO:0006986 | response to unfolded protein | 9/1235 | 140/10880 | 0.982682297489647 | 0.999997914989212 | 0.999997914989212 | BAX/HSPB1/CCND1/CDK5RAP3/BAK1/TM7SF3/BBC3/DN | 9 | FALSE | FALSE |
| robust_up | BP | GO:0061025 | membrane fusion | 9/1235 | 140/10880 | 0.982682297489647 | 0.999997914989212 | 0.999997914989212 | ANXA7/VIPAS39/KIAA0319L/VPS8/BNIP1/STX16/NSFL1C | 9 | FALSE | FALSE |
| robust_up | BP | GO:1905475 | regulation of protein localization to membrane | 9/1235 | 140/10880 | 0.982682297489647 | 0.999997914989212 | 0.999997914989212 | FRRS1L/CAMK2B/GBP1/LYPLAL1/CACNA2D2/CNPY4/SLC | 9 | FALSE | FALSE |
| robust_up | BP | GO:0048511 | rhythmic process | 16/1235 | 219/10880 | 0.982790132754695 | 0.999997914989212 | 0.999997914989212 | NR0B2/MAGED1/GAS2/MAPK10/HNRNPD/ESR1/MDK/H | 16 | FALSE | FALSE |
| robust_up | BP | GO:0006869 | lipid transport | 21/1235 | 273/10880 | 0.982819260367322 | 0.999997914989212 | 0.999997914989212 | PLEKHA8P1/APOA1/APOL6/VPS52/APOO/SLC25A11/OS[illegible] | 21 | FALSE | FALSE |
| robust_up | BP | GO:0048762 | mesenchymal cell differentiation | 14/1235 | 197/10880 | 0.982837011092919 | 0.999997914989212 | 0.999997914989212 | SEMA5A/EXT1/KLHL12/HPN/ADAM8/DACT3/SEMA5B/P | 14 | FALSE | FALSE |
| robust_up | BP | GO:0006885 | regulation of pH | 3/1235 | 65/10880 | 0.982993079429887 | 0.999997914989212 | 0.999997914989212 | TMEM9/SLC9A5/SLC26A6 | 3 | FALSE | FALSE |
| robust_up | BP | GO:0043603 | amide metabolic process | 28/1235 | 347/10880 | 0.983117816483301 | 0.999997914989212 | 0.999997914989212 | HSD17B12/SORL1/APOA1/PPCS/DNPH1/MME/ACOT1/N | 28 | FALSE | FALSE |
| robust_up | BP | GO:0036293 | response to decreased oxygen levels | 19/1235 | 252/10880 | 0.983190771271512 | 0.999997914989212 | 0.999997914989212 | MYOCD/NPPA/ADAM8/NOS1/PAK1/FUNDC1/SOD3/BNI[illegible] | 19 | TRUE | FALSE |
| robust_up | BP | GO:0070201 | regulation of establishment of protein localization | 33/1235 | 399/10880 | 0.983382249940286 | 0.999997914989212 | 0.999997914989212 | MDFIC/SORL1/VSNL1/DYNLL1/NR0B2/ADAM8/LYPLAL1/ | 33 | FALSE | FALSE |
| robust_up | BP | GO:0000966 | RNA 5'-end processing | 1/1235 | 34/10880 | 0.983479628784981 | 0.999997914989212 | 0.999997914989212 | POP5 | 1 | FALSE | FALSE |
| robust_up | BP | GO:0006040 | amino sugar metabolic process | 1/1235 | 34/10880 | 0.983479628784981 | 0.999997914989212 | 0.999997914989212 | GNPDA1 | 1 | FALSE | FALSE |
| robust_up | BP | GO:0010463 | mesenchymal cell proliferation | 1/1235 | 34/10880 | 0.983479628784981 | 0.999997914989212 | 0.999997914989212 | HAND2 | 1 | FALSE | FALSE |
| robust_up | BP | GO:0010762 | regulation of fibroblast migration | 1/1235 | 34/10880 | 0.983479628784981 | 0.999997914989212 | 0.999997914989212 | PAK1 | 1 | FALSE | FALSE |
| robust_up | BP | GO:0033144 | negative regulation of intracellular steroid hormone rec | 1/1235 | 34/10880 | 0.983479628784981 | 0.999997914989212 | 0.999997914989212 | CRY2 | 1 | FALSE | FALSE |
| robust_up | BP | GO:0042304 | regulation of fatty acid biosynthetic process | 1/1235 | 34/10880 | 0.983479628784981 | 0.999997914989212 | 0.999997914989212 | CD74 | 1 | FALSE | FALSE |
| robust_up | BP | GO:0043162 | ubiquitin-dependent protein catabolic process via the m | 1/1235 | 34/10880 | 0.983479628784981 | 0.999997914989212 | 0.999997914989212 | UBAP1L | 1 | FALSE | FALSE |
| robust_up | BP | GO:0045324 | late endosome to vacuole transport | 1/1235 | 34/10880 | 0.983479628784981 | 0.999997914989212 | 0.999997914989212 | LEPROTL1 | 1 | FALSE | FALSE |
| robust_up | BP | GO:0070296 | sarcoplasmic reticulum calcium ion transport | 1/1235 | 34/10880 | 0.983479628784981 | 0.999997914989212 | 0.999997914989212 | NOL3 | 1 | FALSE | FALSE |
| robust_up | BP | GO:0006112 | energy reserve metabolic process | 4/1235 | 79/10880 | 0.983551998833411 | 0.999997914989212 | 0.999997914989212 | PPP1R3C/ACADM/POMC/PCDH12 | 4 | FALSE | FALSE |
| robust_up | BP | GO:0090130 | tissue migration | 4/1235 | 79/10880 | 0.983551998833411 | 0.999997914989212 | 0.999997914989212 | EVL/KIT/ENPP2/ITGA2 | 4 | FALSE | FALSE |
| robust_up | BP | GO:0016311 | dephosphorylation | 7/1235 | 117/10880 | 0.983658878158276 | 0.999997914989212 | 0.999997914989212 | PPP2R2A/INPP5D/PTPRC/DUSP28/CDK5RAP3/DUSP15/E | 7 | FALSE | FALSE |
| robust_up | BP | GO:0062013 | positive regulation of small molecule metabolic process | 7/1235 | 117/10880 | 0.983658878158276 | 0.999997914989212 | 0.999997914989212 | APOA1/SIRT7/UCHL1/FGF1/NDUFC2/SNCA/CD74 | 7 | FALSE | FALSE |
| robust_up | BP | GO:0006338 | chromatin remodeling | 42/1235 | 491/10880 | 0.983700368442004 | 0.999997914989212 | 0.999997914989212 | HDAC9/VRK1/MYOCD/MEAF6/PRMT2/SMYD5/CHTOP/N | 42 | FALSE | FALSE |
| robust_up | BP | GO:0045787 | positive regulation of cell cycle | 16/1235 | 220/10880 | 0.983723237108171 | 0.999997914989212 | 0.999997914989212 | CCND1/FNTB/MAD2L1/SMOC2/CDC25A/RHNO1/CCND2 | 16 | FALSE | FALSE |
| robust_up | BP | GO:0001822 | kidney development | 17/1235 | 231/10880 | 0.983781095029461 | 0.999997914989212 | 0.999997914989212 | ODC1/BAX/EXT1/MME/MAGED1/PRDM1/NLE1/IRX3/FG | 17 | FALSE | FALSE |
| robust_up | BP | GO:0006109 | regulation of carbohydrate metabolic process | 9/1235 | 141/10880 | 0.983817773034048 | 0.999997914989212 | 0.999997914989212 | PPP1R3C/ACADM/SIRT7/UCHL1/SESN2/IER3/POMC/NR3 | 9 | FALSE | FALSE |
| robust_up | BP | GO:1902905 | positive regulation of supramolecular fiber organization | 9/1235 | 141/10880 | 0.983817773034048 | 0.999997914989212 | 0.999997914989212 | SEMA5A/APOA1/FHOD3/SLAIN1/EVL/PAK1/CLU/BIN1/L | 9 | FALSE | FALSE |
| robust_up | BP | GO:0009896 | positive regulation of catabolic process | 40/1235 | 471/10880 | 0.983833372043568 | 0.999997914989212 | 0.999997914989212 | BAX/SORL1/ZNF268/STK38L/ASB5/ADAM8/SUMO1/DAC | 40 | FALSE | FALSE |
| robust_up | BP | GO:0042594 | response to starvation | 13/1235 | 187/10880 | 0.983981763967435 | 0.999997914989212 | 0.999997914989212 | IMPACT/GABARAPL2/ACADM/PAK1/SESN2/BNIP1/PRMT | 13 | FALSE | FALSE |
| robust_up | BP | GO:0006892 | post-Golgi vesicle-mediated transport | 6/1235 | 105/10880 | 0.98401352500408 | 0.999997914989212 | 0.999997914989212 | KIF13A/SORL1/BBS2/VPS52/LYPLAL1/GGA3 | 6 | FALSE | FALSE |
| robust_up | BP | GO:0070936 | protein K48-linked ubiquitination | 6/1235 | 105/10880 | 0.98401352500408 | 0.999997914989212 | 0.999997914989212 | RNF170/CDC23/RBX1/UBE2D1/TTC3/SKP2 | 6 | FALSE | FALSE |
| robust_up | BP | GO:0072175 | epithelial tube formation | 6/1235 | 105/10880 | 0.98401352500408 | 0.999997914989212 | 0.999997914989212 | PRKACB/MKS1/IRX3/KDM2B/CTHRC1/SPECC1L | 6 | FALSE | FALSE |
| robust_up | BP | GO:0010718 | positive regulation of epithelial to mesenchymal transiti | 2/1235 | 51/10880 | 0.984020106622326 | 0.999997914989212 | 0.999997914989212 | ADAM8/MDK | 2 | FALSE | FALSE |
| robust_up | BP | GO:0032412 | regulation of monoatomic ion transmembrane transport | 2/1235 | 51/10880 | 0.984020106622326 | 0.999997914989212 | 0.999997914989212 | SUMO1/CACNB3 | 2 | FALSE | FALSE |
| robust_up | BP | GO:1901699 | cellular response to nitrogen compound | 40/1235 | 472/10880 | 0.984466277770437 | 0.999997914989212 | 0.999997914989212 | HDAC9/SORL1/APOA1/NPPA/APLP1/LEPROTL1/ITGA4/O | 40 | TRUE | FALSE |
| robust_up | BP | GO:0061515 | myeloid cell development | 3/1235 | 66/10880 | 0.984517854314289 | 0.999997914989212 | 0.999997914989212 | LYAR/FLVCR1/KIT | 3 | FALSE | FALSE |
| robust_up | BP | GO:0001701 | in utero embryonic development | 26/1235 | 328/10880 | 0.984527168154744 | 0.999997914989212 | 0.999997914989212 | TTLL1/PRDM1/SF3B6/PSPH/TMEM231/RPA1/CHTOP/AR | 26 | FALSE | FALSE |
| robust_up | BP | GO:0045596 | negative regulation of cell differentiation | 38/1235 | 452/10880 | 0.984657380839452 | 0.999997914989212 | 0.999997914989212 | SEMA5A/HMG20A/MYOCD/SORL1/RGS2/CCND1/THY1/[illegible] | 38 | FALSE | FALSE |
| robust_up | BP | GO:0031589 | cell-substrate adhesion | 22/1235 | 286/10880 | 0.984729436688532 | 0.999997914989212 | 0.999997914989212 | JAM3/HSD17B12/APOA1/THY1/COL16A1/GBP1/PIP5K1A | 22 | FALSE | FALSE |
| robust_up | BP | GO:0032434 | regulation of proteasomal ubiquitin-dependent protein c | 7/1235 | 118/10880 | 0.984821426253728 | 0.999997914989212 | 0.999997914989212 | SUMO1/RCHY1/CLU/PSMD10/RBX1/DNAJB2/ZNF418 | 7 | FALSE | FALSE |
| robust_up | BP | GO:0035967 | cellular response to topologically incorrect protein | 7/1235 | 118/10880 | 0.984821426253728 | 0.999997914989212 | 0.999997914989212 | BAX/CCND1/CDK5RAP3/AKIRIN2/BAK1/TM7SF3/BBC3 | 7 | FALSE | FALSE |
| robust_up | BP | GO:0042063 | gliogenesis | 19/1235 | 254/10880 | 0.984871115781114 | 0.999997914989212 | 0.999997914989212 | IL34/GFAP/ATXN1/TENM4/CLCN2/MDK/SOD1/ARSG/CL | 19 | FALSE | FALSE |
| robust_up | BP | GO:0003018 | vascular process in circulatory system | 13/1235 | 188/10880 | 0.984919426216879 | 0.999997914989212 | 0.999997914989212 | EXT1/RGS2/NPPA/BBS2/SLC6A13/ITGA4/NOS1/APLN/S | 13 | TRUE | FALSE |
| robust_up | BP | GO:0002886 | regulation of myeloid leukocyte mediated immunity | 1/1235 | 35/10880 | 0.985360751636774 | 0.999997914989212 | 0.999997914989212 | POMC | 1 | FALSE | FALSE |
| robust_up | BP | GO:0003180 | aortic valve morphogenesis | 1/1235 | 35/10880 | 0.985360751636774 | 0.999997914989212 | 0.999997914989212 | NPPA | 1 | TRUE | FALSE |
| robust_up | BP | GO:0006497 | protein lipidation | 1/1235 | 35/10880 | 0.985360751636774 | 0.999997914989212 | 0.999997914989212 | RABL3 | 1 | FALSE | FALSE |
| robust_up | BP | GO:2000008 | regulation of protein localization to cell surface | 1/1235 | 35/10880 | 0.985360751636774 | 0.999997914989212 | 0.999997914989212 | ASTN2 | 1 | FALSE | FALSE |

| set | ONTOLOGY | ID | Description | GeneRatio | BgRatio | pvalue | p.adjust | qvalue | geneID | Count | contains_NPPA | contains_NPPB |
|---|---|---|---|---|---|---|---|---|---|---|---|---|
| robust_up | BP | GO:0022898 | regulation of transmembrane transporter activity | 2/1235 | 52/10880 | 0.985600338625856 | 0.999997914989212 | 0.999997914989212 | SUMO1/CACNB3 | 2 | FALSE | FALSE |
| robust_up | BP | GO:0035329 | hippo signaling | 2/1235 | 52/10880 | 0.985600338625856 | 0.999997914989212 | 0.999997914989212 | ARRDC3/MOB1B | 2 | FALSE | FALSE |
| robust_up | BP | GO:0043470 | regulation of carbohydrate catabolic process | 2/1235 | 52/10880 | 0.985600338625856 | 0.999997914989212 | 0.999997914989212 | UCHL1/IER3 | 2 | FALSE | FALSE |
| robust_up | BP | GO:0046513 | ceramide biosynthetic process | 2/1235 | 52/10880 | 0.985600338625856 | 0.999997914989212 | 0.999997914989212 | B4GALNT1/CASP1 | 2 | FALSE | FALSE |
| robust_up | BP | GO:1901799 | negative regulation of proteasomal protein catabolic prc | 2/1235 | 52/10880 | 0.985600338625856 | 0.999997914989212 | 0.999997914989212 | GABARAPL2/RBX1 | 2 | FALSE | FALSE |
| robust_up | BP | GO:0051223 | regulation of protein transport | 25/1235 | 319/10880 | 0.985606120141655 | 0.999997914989212 | 0.999997914989212 | MDFIC/SORL1/VSNL1/DYNLL1/NR0B2/ADAM8/LYPLAL1 | 25 | FALSE | FALSE |
| robust_up | BP | GO:0062197 | cellular response to chemical stress | 20/1235 | 266/10880 | 0.985803301006622 | 0.999997914989212 | 0.999997914989212 | PYCR2/NPPA/CBX8/RAD52/TRPV3/PEX12/CLCN2/SOD1/ | 20 | TRUE | FALSE |
| robust_up | BP | GO:0141091 | transforming growth factor beta receptor superfamily s | 20/1235 | 266/10880 | 0.985803301006622 | 0.999997914989212 | 0.999997914989212 | MYOCD/SORL1/EXT1/PMEPA1/SFRP4/FZD1/RASL11B/AS | 20 | FALSE | FALSE |
| robust_up | BP | GO:0002181 | cytoplasmic translation | 13/1235 | 189/10880 | 0.98580654677134 | 0.999997914989212 | 0.999997914989212 | IMPACT/FBXO4/EIF2D/DENR/SMYD5/METTL18/HNRNPD | 13 | FALSE | FALSE |
| robust_up | BP | GO:0140694 | membraneless organelle assembly | 29/1235 | 362/10880 | 0.986304060760979 | 0.999997914989212 | 0.999997914989212 | MZT1/FHOD3/SKA2/MYL2/BICD1/FBXO4/RPS27L/KIAA | 29 | FALSE | FALSE |
| robust_up | BP | GO:0043244 | regulation of protein-containing complex disassembly | 6/1235 | 107/10880 | 0.986313846227114 | 0.999997914989212 | 0.999997914989212 | SEMA5A/MID1/CIB1/ARHGEF2/BBOF1/SPECC1L | 6 | FALSE | FALSE |
| robust_up | BP | GO:0007599 | hemostasis | 11/1235 | 167/10880 | 0.986501410648707 | 0.999997914989212 | 0.999997914989212 | TSPAN9/PAFAH2/HSPB1/DGKE/TSPAN32/F3/BLOC1S4/H | 11 | FALSE | FALSE |
| robust_up | BP | GO:0001654 | eye development | 20/1235 | 267/10880 | 0.986527852239942 | 0.999997914989212 | 0.999997914989212 | BAX/IRX5/BBS10/THY1/TTC8/PRDM1/LIMK2/TMEM23 | 20 | FALSE | FALSE |
| robust_up | BP | GO:0040017 | positive regulation of locomotion | 37/1235 | 445/10880 | 0.986559660799692 | 0.999997914989212 | 0.999997914989212 | JAM3/HDAC9/SEMA5A/HSPB1/ZNF268/THY1/IL34/SPN/ | 37 | FALSE | FALSE |
| robust_up | BP | GO:0002274 | myeloid leukocyte activation | 9/1235 | 144/10880 | 0.986824353194222 | 0.999997914989212 | 0.999997914989212 | PTPRC/TSPAN32/CLU/PTGDS/IFNGR2/ITGB6/KIT/SNCA/ | 9 | FALSE | FALSE |
| robust_up | BP | GO:0034063 | stress granule assembly | 1/1235 | 36/10880 | 0.987027830634338 | 0.999997914989212 | 0.999997914989212 | BICD1 | 1 | FALSE | FALSE |
| robust_up | BP | GO:0046460 | neutral lipid biosynthetic process | 1/1235 | 36/10880 | 0.987027830634338 | 0.999997914989212 | 0.999997914989212 | GPAM | 1 | FALSE | FALSE |
| robust_up | BP | GO:0046463 | acylglycerol biosynthetic process | 1/1235 | 36/10880 | 0.987027830634338 | 0.999997914989212 | 0.999997914989212 | GPAM | 1 | FALSE | FALSE |
| robust_up | BP | GO:0046466 | membrane lipid catabolic process | 1/1235 | 36/10880 | 0.987027830634338 | 0.999997914989212 | 0.999997914989212 | ENPP2 | 1 | FALSE | FALSE |
| robust_up | BP | GO:0002275 | myeloid cell activation involved in immune response | 2/1235 | 53/10880 | 0.987028083969883 | 0.999997914989212 | 0.999997914989212 | PTGDS/KIT | 2 | FALSE | FALSE |
| robust_up | BP | GO:0045600 | positive regulation of fat cell differentiation | 2/1235 | 53/10880 | 0.987028083969883 | 0.999997914989212 | 0.999997914989212 | NAPEPLD/CCDC3 | 2 | FALSE | FALSE |
| robust_up | BP | GO:0010906 | regulation of glucose metabolic process | 4/1235 | 82/10880 | 0.987346408899008 | 0.999997914989212 | 0.999997914989212 | ACADM/SIRT7/SESN2/NR3C1 | 4 | FALSE | FALSE |
| robust_up | BP | GO:0051851 | host-mediated perturbation of symbiont process | 4/1235 | 82/10880 | 0.987346408899008 | 0.999997914989212 | 0.999997914989212 | HPN/NAPEPLD/LY6E/CD74 | 4 | FALSE | FALSE |
| robust_up | BP | GO:0009749 | response to glucose | 8/1235 | 133/10880 | 0.987685735236943 | 0.999997914989212 | 0.999997914989212 | VSNL1/DYNLL1/NR0B2/PFKL/SESN2/GPR27/GPAM/SAR | 8 | FALSE | FALSE |
| robust_up | BP | GO:0071222 | cellular response to lipopolysaccharide | 8/1235 | 133/10880 | 0.987685735236943 | 0.999997914989212 | 0.999997914989212 | PABPN1/CXCL9/CMPK2/B2M/CASP1/MEF2C/CARD8/HM | 8 | FALSE | FALSE |
| robust_up | BP | GO:0007507 | heart development | 41/1235 | 488/10880 | 0.98773060244013 | 0.999997914989212 | 0.999997914989212 | HDAC9/PDLIM2/MYOCD/EXT1/RGS2/NPPA/FHOD3/MYL | 41 | TRUE | FALSE |
| robust_up | BP | GO:0009743 | response to carbohydrate | 10/1235 | 157/10880 | 0.987870977440676 | 0.999997914989212 | 0.999997914989212 | VSNL1/DYNLL1/NR0B2/PFKL/SESN2/GPR27/SLC26A6/G | 10 | FALSE | FALSE |
| robust_up | BP | GO:0030335 | positive regulation of cell migration | 35/1235 | 427/10880 | 0.987928033432772 | 0.999997914989212 | 0.999997914989212 | JAM3/HDAC9/SEMA5A/HSPB1/ZNF268/THY1/IL34/SPN/ | 35 | FALSE | FALSE |
| robust_up | BP | GO:0055080 | monoatomic cation homeostasis | 32/1235 | 396/10880 | 0.987932237749616 | 0.999997914989212 | 0.999997914989212 | BAX/EXT1/GRM1/SLC25A27/THY1/FECH/CXCL9/TNNI3/ | 32 | FALSE | FALSE |
| robust_up | BP | GO:0010507 | negative regulation of autophagy | 5/1235 | 96/10880 | 0.988133184697767 | 0.999997914989212 | 0.999997914989212 | STK38L/USP30/ZKSCAN3/RBX1/SNCA | 5 | FALSE | FALSE |
| robust_up | BP | GO:0010827 | regulation of D-glucose transmembrane transport | 2/1235 | 54/10880 | 0.9883175646983 | 0.999997914989212 | 0.999997914989212 | CLTCL1/SLC25A27 | 2 | FALSE | FALSE |
| robust_up | BP | GO:0034142 | toll-like receptor 4 signaling pathway | 2/1235 | 54/10880 | 0.9883175646983 | 0.999997914989212 | 0.999997914989212 | OAS1/TRIL | 2 | FALSE | FALSE |
| robust_up | BP | GO:0071347 | cellular response to interleukin-1 | 3/1235 | 69/10880 | 0.988345350016042 | 0.999997914989212 | 0.999997914989212 | GBP1/IL1RAP/CASP1 | 3 | FALSE | FALSE |
| robust_up | BP | GO:0008037 | cell recognition | 4/1235 | 83/10880 | 0.988414341747578 | 0.999997914989212 | 0.999997914989212 | SEMA5A/EXT1/PCDH12/CNTNAP3 | 4 | FALSE | FALSE |
| robust_up | BP | GO:0150063 | visual system development | 20/1235 | 270/10880 | 0.988504221939005 | 0.999997914989212 | 0.999997914989212 | BAX/IRX5/BBS10/THY1/TTC8/PRDM1/LIMK2/TMEM23 | 20 | FALSE | FALSE |
| robust_up | BP | GO:0014044 | Schwann cell development | 1/1235 | 37/10880 | 0.98850520329817 | 0.999997914989212 | 0.999997914989212 | SOD1 | 1 | FALSE | FALSE |
| robust_up | BP | GO:0032330 | regulation of chondrocyte differentiation | 1/1235 | 37/10880 | 0.98850520329817 | 0.999997914989212 | 0.999997914989212 | MDK | 1 | FALSE | FALSE |
| robust_up | BP | GO:0034204 | lipid translocation | 1/1235 | 37/10880 | 0.98850520329817 | 0.999997914989212 | 0.999997914989212 | SERINC5 | 1 | FALSE | FALSE |
| robust_up | BP | GO:0043114 | regulation of vascular permeability | 1/1235 | 37/10880 | 0.98850520329817 | 0.999997914989212 | 0.999997914989212 | NPPA | 1 | TRUE | FALSE |
| robust_up | BP | GO:0044794 | host-mediated activation of viral process | 1/1235 | 37/10880 | 0.98850520329817 | 0.999997914989212 | 0.999997914989212 | HPN | 1 | FALSE | FALSE |
| robust_up | BP | GO:0045599 | negative regulation of fat cell differentiation | 1/1235 | 37/10880 | 0.98850520329817 | 0.999997914989212 | 0.999997914989212 | CCDC85B | 1 | FALSE | FALSE |
| robust_up | BP | GO:1901532 | regulation of hematopoietic progenitor cell differentiati | 1/1235 | 37/10880 | 0.98850520329817 | 0.999997914989212 | 0.999997914989212 | ZNHIT1 | 1 | FALSE | FALSE |
| robust_up | BP | GO:0110053 | regulation of actin filament organization | 15/1235 | 215/10880 | 0.98851373079417 | 0.999997914989212 | 0.999997914989212 | SEMA5A/APOA1/FHOD3/TTC8/WASH6P/EVL/RGS4/PAK1 | 15 | FALSE | FALSE |
| robust_up | BP | GO:0022408 | negative regulation of cell-cell adhesion | 8/1235 | 134/10880 | 0.98854299162947 | 0.999997914989212 | 0.999997914989212 | APOA1/SPN/TSPAN32/MDK/GNRH1/CD74/LGALS1/SPEC | 8 | FALSE | FALSE |
| robust_up | BP | GO:0071453 | cellular response to oxygen levels | 8/1235 | 134/10880 | 0.98854299162947 | 0.999997914989212 | 0.999997914989212 | ADAM8/SIRT4/NOL3/INHBA/PIN1/BBC3/MDM4/CCNB1 | 8 | FALSE | FALSE |
| robust_up | BP | GO:0006888 | endoplasmic reticulum to Golgi vesicle-mediated transpo | 7/1235 | 122/10880 | 0.988742574933748 | 0.999997914989212 | 0.999997914989212 | SORL1/LMAN2L/TMED4/TRAPPC2/KLHL12/PDCD6/LMF1 | 7 | FALSE | FALSE |
| robust_up | BP | GO:1903313 | positive regulation of mRNA metabolic process | 7/1235 | 122/10880 | 0.988742574933748 | 0.999997914989212 | 0.999997914989212 | HNRNPD/CNOT3/RBX1/POLR2G/CPEB3/CCNB1/DCP2 | 7 | FALSE | FALSE |
| robust_up | BP | GO:0007409 | axonogenesis | 24/1235 | 314/10880 | 0.989071812520093 | 0.999997914989212 | 0.999997914989212 | SEMA5A/EXT1/THY1/BRSK1/MAP6/TTC8/APLP1/ITGA4 | 24 | FALSE | FALSE |
| robust_up | BP | GO:0006612 | protein targeting to membrane | 5/1235 | 97/10880 | 0.989080139854523 | 0.999997914989212 | 0.999997914989212 | SEC61A2/PAK1/MIEF2/TRAM1L1/CIB1 | 5 | FALSE | FALSE |
| robust_up | BP | GO:0048858 | cell projection morphogenesis | 39/1235 | 471/10880 | 0.989341662771815 | 0.999997914989212 | 0.999997914989212 | SEMA5A/EXT1/CAMK2B/IMPACT/HPRT1/THY1/BRSK1/M | 39 | FALSE | FALSE |
| robust_up | BP | GO:0000910 | cytokinesis | 8/1235 | 135/10880 | 0.989344219966007 | 0.999997914989212 | 0.999997914989212 | KIF13A/UNC119/KLHL13/CETN2/STMN1/PIN1/CNTROB/ | 8 | FALSE | FALSE |
| robust_up | BP | GO:0035904 | aorta development | 2/1235 | 55/10880 | 0.989481742108197 | 0.999997914989212 | 0.999997914989212 | PRDM1/EFEMP2 | 2 | FALSE | FALSE |
| robust_up | BP | GO:0070301 | cellular response to hydrogen peroxide | 2/1235 | 55/10880 | 0.989481742108197 | 0.999997914989212 | 0.999997914989212 | NPPA/CBX8 | 2 | TRUE | FALSE |
| robust_up | BP | GO:0007584 | response to nutrient | 7/1235 | 123/10880 | 0.989562299601242 | 0.999997914989212 | 0.999997914989212 | CCND1/GDAP1/PENK/PRMT1/SLC22A4/CYP26B1/ITGA2 | 7 | FALSE | FALSE |
| robust_up | BP | GO:0048880 | sensory system development | 20/1235 | 272/10880 | 0.989670645387495 | 0.999997914989212 | 0.999997914989212 | BAX/IRX5/BBS10/THY1/TTC8/PRDM1/LIMK2/TMEM23 | 20 | FALSE | FALSE |
| robust_up | BP | GO:0070482 | response to oxygen levels | 20/1235 | 272/10880 | 0.989670645387495 | 0.999997914989212 | 0.999997914989212 | MYOCD/NPPA/DPM1/ADAM8/NOS1/PAK1/FUNDC1/SOD | 20 | TRUE | FALSE |
| robust_up | BP | GO:0010171 | body morphogenesis | 1/1235 | 38/10880 | 0.989814441878522 | 0.999997914989212 | 0.999997914989212 | FLVCR1 | 1 | FALSE | FALSE |
| robust_up | BP | GO:0010907 | positive regulation of glucose metabolic process | 1/1235 | 38/10880 | 0.989814441878522 | 0.999997914989212 | 0.999997914989212 | SIRT7 | 1 | FALSE | FALSE |
| robust_up | BP | GO:0030835 | negative regulation of actin filament depolymerization | 1/1235 | 38/10880 | 0.989814441878522 | 0.999997914989212 | 0.999997914989212 | SPECC1L | 1 | FALSE | FALSE |
| robust_up | BP | GO:0032509 | endosome transport via multivesicular body sorting pat | 1/1235 | 38/10880 | 0.989814441878522 | 0.999997914989212 | 0.999997914989212 | LEPROTL1 | 1 | FALSE | FALSE |
| robust_up | BP | GO:0050680 | negative regulation of epithelial cell proliferation | 5/1235 | 98/10880 | 0.989955160644329 | 0.999997914989212 | 0.999997914989212 | HPN/MAGED1/B2M/MEF2C/IFT80 | 5 | FALSE | FALSE |
| robust_up | BP | GO:0048812 | neuron projection morphogenesis | 37/1235 | 452/10880 | 0.990016468068477 | 0.999997914989212 | 0.999997914989212 | SEMA5A/EXT1/CAMK2B/IMPACT/HPRT1/THY1/BRSK1/M | 37 | FALSE | FALSE |

| set | ONTOLOGY | ID | Description | GeneRatio | BgRatio | pvalue | p.adjust | qvalue | geneID | Count | contains_NPPA | contains_NPPB |
|---|---|---|---|---|---|---|---|---|---|---|---|---|
| robust_up | BP | GO:0019827 | stem cell population maintenance | 9/1235 | 148/10880 | 0.990030131417895 | 0.999997914989212 | 0.999997914989212 | CNOT3/PTN/KDM2B/PHF19/FZD7/SMARCE1/KIT/NKAP/ | 9 | FALSE | FALSE |
| robust_up | BP | GO:0061013 | regulation of mRNA catabolic process | 10/1235 | 160/10880 | 0.990097639676876 | 0.999997914989212 | 0.999997914989212 | HNRNPD/AGO1/CNOT3/RBM10/RBX1/TRAF2/POLR2G/A | 10 | FALSE | FALSE |
| robust_up | BP | GO:0032386 | regulation of intracellular transport | 16/1235 | 229/10880 | 0.990266867957056 | 0.999997914989212 | 0.999997914989212 | MDFIC/SORL1/DYNLL1/XPO4/PKIA/SUMO1/OAZ2/SIRT | 16 | FALSE | FALSE |
| robust_up | BP | GO:1990138 | neuron projection extension | 7/1235 | 124/10880 | 0.990325684232403 | 0.999997914989212 | 0.999997914989212 | SEMA5A/IMPACT/ITGA4/SEMA5B/PAK1/SLC23A2/SEMA | 7 | FALSE | FALSE |
| robust_up | BP | GO:0008593 | regulation of Notch signaling pathway | 3/1235 | 71/10880 | 0.990372226210719 | 0.999997914989212 | 0.999997914989212 | GAS2/NLE1/KIT | 3 | FALSE | FALSE |
| robust_up | BP | GO:0097352 | autophagosome maturation | 2/1235 | 56/10880 | 0.990532419440102 | 0.999997914989212 | 0.999997914989212 | GABARAPL2/MFSD8 | 2 | FALSE | FALSE |
| robust_up | BP | GO:0060485 | mesenchyme development | 17/1235 | 241/10880 | 0.990741263274733 | 0.999997914989212 | 0.999997914989212 | SEMA5A/EXT1/KLHL12/HPN/ADAM8/DACT3/SEMA5B/P | 17 | FALSE | FALSE |
| robust_up | BP | GO:0001649 | osteoblast differentiation | 11/1235 | 173/10880 | 0.990887502645033 | 0.999997914989212 | 0.999997914989212 | ATRAID/FZD1/SIRT7/ACVR2A/PENK/VEGFC/HAND2/MEN | 11 | FALSE | FALSE |
| robust_up | BP | GO:0006509 | membrane protein ectodomain proteolysis | 1/1235 | 39/10880 | 0.990974667324015 | 0.999997914989212 | 0.999997914989212 | ADAM8 | 1 | FALSE | FALSE |
| robust_up | BP | GO:0032527 | protein exit from endoplasmic reticulum | 1/1235 | 39/10880 | 0.990974667324015 | 0.999997914989212 | 0.999997914989212 | SORL1 | 1 | FALSE | FALSE |
| robust_up | BP | GO:0035330 | regulation of hippo signaling | 1/1235 | 39/10880 | 0.990974667324015 | 0.999997914989212 | 0.999997914989212 | ARRDC3 | 1 | FALSE | FALSE |
| robust_up | BP | GO:0070979 | protein K11-linked ubiquitination | 1/1235 | 39/10880 | 0.990974667324015 | 0.999997914989212 | 0.999997914989212 | CDC23 | 1 | FALSE | FALSE |
| robust_up | BP | GO:1903539 | protein localization to postsynaptic membrane | 1/1235 | 39/10880 | 0.990974667324015 | 0.999997914989212 | 0.999997914989212 | CACNA2D2 | 1 | FALSE | FALSE |
| robust_up | BP | GO:0019915 | lipid storage | 3/1235 | 72/10880 | 0.991253701442325 | 0.999997914989212 | 0.999997914989212 | APOA1/B4GALNT1/CRY2 | 3 | FALSE | FALSE |
| robust_up | BP | GO:0170062 | nutrient storage | 3/1235 | 72/10880 | 0.991253701442325 | 0.999997914989212 | 0.999997914989212 | APOA1/B4GALNT1/CRY2 | 3 | FALSE | FALSE |
| robust_up | BP | GO:0030003 | intracellular monoatomic cation homeostasis | 26/1235 | 340/10880 | 0.991343192286968 | 0.999997914989212 | 0.999997914989212 | BAX/GRM1/SLC25A27/THY1/CXCL9/TNNI3/TMEM9/PTP | 26 | FALSE | FALSE |
| robust_up | BP | GO:1903530 | regulation of secretion by cell | 26/1235 | 340/10880 | 0.991343192286968 | 0.999997914989212 | 0.999997914989212 | SCAMP5/CADPS/VSNL1/DYNLL1/NR0B2/ADAM8/PFKL/R | 26 | FALSE | FALSE |
| robust_up | BP | GO:0051701 | biological process involved in interaction with host | 8/1235 | 138/10880 | 0.991444350867092 | 0.999997914989212 | 0.999997914989212 | TNFRSF4/IFIT1/KIAA0319L/TPCN1/ITGB6/CD74/ITGA2/L | 8 | FALSE | FALSE |
| robust_up | BP | GO:0042058 | regulation of epidermal growth factor receptor signalin | 2/1235 | 57/10880 | 0.991480337521566 | 0.999997914989212 | 0.999997914989212 | NPPA/IFI6 | 2 | TRUE | FALSE |
| robust_up | BP | GO:0050801 | monoatomic ion homeostasis | 32/1235 | 404/10880 | 0.991609806913032 | 0.999997914989212 | 0.999997914989212 | BAX/EXT1/GRM1/SLC25A27/THY1/FECH/CXCL9/TNNI3/ | 32 | FALSE | FALSE |
| robust_up | BP | GO:0003007 | heart morphogenesis | 14/1235 | 209/10880 | 0.991650727701699 | 0.999997914989212 | 0.999997914989212 | EXT1/MYL2/TNNI3/TNNI1/CCDC40/FZD1/MKS1/FZD2/ | 14 | FALSE | FALSE |
| robust_up | BP | GO:0010876 | lipid localization | 21/1235 | 287/10880 | 0.991718505838667 | 0.999997914989212 | 0.999997914989212 | PLEKHA8P1/APOA1/APOL6/VPS52/APOO/SLC25A11/OS[illegible] | 21 | FALSE | FALSE |
| robust_up | BP | GO:0051046 | regulation of secretion | 29/1235 | 373/10880 | 0.991822715849398 | 0.999997914989212 | 0.999997914989212 | SCAMP5/CADPS/VSNL1/DYNLL1/NR0B2/ADAM8/PFKL/R | 29 | FALSE | FALSE |
| robust_up | BP | GO:0051258 | protein polymerization | 16/1235 | 232/10880 | 0.991839679869521 | 0.999997914989212 | 0.999997914989212 | MZT1/LRRC49/TTLL1/SLAIN1/MSRB2/EVL/MAPRE3/PAK | 16 | FALSE | FALSE |
| robust_up | BP | GO:0120039 | plasma membrane bounded cell projection morphogene | 38/1235 | 467/10880 | 0.991850350735201 | 0.999997914989212 | 0.999997914989212 | SEMA5A/EXT1/CAMK2B/IMPACT/HPRT1/THY1/BRSK1/M | 38 | FALSE | FALSE |
| robust_up | BP | GO:0007265 | Ras protein signal transduction | 4/1235 | 87/10880 | 0.991886631230178 | 0.999997914989212 | 0.999997914989212 | RABL3/RAPGEF6/PLK2/RALGPS1 | 4 | FALSE | FALSE |
| robust_up | BP | GO:0098727 | maintenance of cell number | 9/1235 | 151/10880 | 0.991938998766843 | 0.999997914989212 | 0.999997914989212 | CNOT3/PTN/KDM2B/PHF19/FZD7/SMARCE1/KIT/NKAP/ | 9 | FALSE | FALSE |
| robust_up | BP | GO:0001756 | somitogenesis | 1/1235 | 40/10880 | 0.992002827627939 | 0.999997914989212 | 0.999997914989212 | NLE1 | 1 | FALSE | FALSE |
| robust_up | BP | GO:0003176 | aortic valve development | 1/1235 | 40/10880 | 0.992002827627939 | 0.999997914989212 | 0.999997914989212 | NPPA | 1 | TRUE | FALSE |
| robust_up | BP | GO:0033344 | cholesterol efflux | 1/1235 | 40/10880 | 0.992002827627939 | 0.999997914989212 | 0.999997914989212 | APOA1 | 1 | FALSE | FALSE |
| robust_up | BP | GO:0034314 | Arp2/3 complex-mediated actin nucleation | 1/1235 | 40/10880 | 0.992002827627939 | 0.999997914989212 | 0.999997914989212 | WASH6P | 1 | FALSE | FALSE |
| robust_up | BP | GO:0045022 | early endosome to late endosome transport | 1/1235 | 40/10880 | 0.992002827627939 | 0.999997914989212 | 0.999997914989212 | WDR91 | 1 | FALSE | FALSE |
| robust_up | BP | GO:0060425 | lung morphogenesis | 1/1235 | 40/10880 | 0.992002827627939 | 0.999997914989212 | 0.999997914989212 | EXT1 | 1 | FALSE | FALSE |
| robust_up | BP | GO:0062237 | protein localization to postsynapse | 1/1235 | 40/10880 | 0.992002827627939 | 0.999997914989212 | 0.999997914989212 | CACNA2D2 | 1 | FALSE | FALSE |
| robust_up | BP | GO:1990089 | response to nerve growth factor | 1/1235 | 40/10880 | 0.992002827627939 | 0.999997914989212 | 0.999997914989212 | CIB1 | 1 | FALSE | FALSE |
| robust_up | BP | GO:1990090 | cellular response to nerve growth factor stimulus | 1/1235 | 40/10880 | 0.992002827627939 | 0.999997914989212 | 0.999997914989212 | CIB1 | 1 | FALSE | FALSE |
| robust_up | BP | GO:0071219 | cellular response to molecule of bacterial origin | 8/1235 | 139/10880 | 0.992053242709037 | 0.999997914989212 | 0.999997914989212 | PABPN1/CXCL9/CMPK2/B2M/CASP1/MEF2C/CARD8/HM | 8 | FALSE | FALSE |
| robust_up | BP | GO:0000041 | transition metal ion transport | 3/1235 | 73/10880 | 0.992057011808833 | 0.999997914989212 | 0.999997914989212 | SLC30A1/B2M/FLVCR1 | 3 | FALSE | FALSE |
| robust_up | BP | GO:0006401 | RNA catabolic process | 21/1235 | 288/10880 | 0.9921530807575 | 0.999997914989212 | 0.999997914989212 | ZCCHC17/LSM7/OAS2/AGO4/HNRNPD/SLFN13/AGO1/C[illegible] | 21 | FALSE | FALSE |
| robust_up | BP | GO:0021782 | glial cell development | 5/1235 | 101/10880 | 0.992198010002035 | 0.999997914989212 | 0.999997914989212 | GFAP/TENM4/MDK/SOD1/CLU | 5 | FALSE | FALSE |
| robust_up | BP | GO:0001503 | ossification | 22/1235 | 299/10880 | 0.992199547811788 | 0.999997914989212 | 0.999997914989212 | EXT1/TUFT1/CLEC11A/ISG15/ATRAID/LRRC17/PAM16/ | 22 | FALSE | FALSE |
| robust_up | BP | GO:0030032 | lamellipodium assembly | 2/1235 | 58/10880 | 0.992335263639341 | 0.999997914989212 | 0.999997914989212 | FSCN1/KIT | 2 | FALSE | FALSE |
| robust_up | BP | GO:0032409 | regulation of transporter activity | 2/1235 | 58/10880 | 0.992335263639341 | 0.999997914989212 | 0.999997914989212 | SUMO1/CACNB3 | 2 | FALSE | FALSE |
| robust_up | BP | GO:0032835 | glomerulus development | 2/1235 | 58/10880 | 0.992335263639341 | 0.999997914989212 | 0.999997914989212 | EXT1/MEF2C | 2 | FALSE | FALSE |
| robust_up | BP | GO:0071277 | cellular response to calcium ion | 2/1235 | 58/10880 | 0.992335263639341 | 0.999997914989212 | 0.999997914989212 | MEF2C/LGMN | 2 | FALSE | FALSE |
| robust_up | BP | GO:0032271 | regulation of protein polymerization | 10/1235 | 164/10880 | 0.992477234787895 | 0.999997914989212 | 0.999997914989212 | SLAIN1/EVL/MAPRE3/PAK1/STMN1/EML2/PRUNE1/SSH[illegible] | 10 | FALSE | FALSE |
| robust_up | BP | GO:0060560 | developmental growth involved in morphogenesis | 11/1235 | 176/10880 | 0.992543758838658 | 0.999997914989212 | 0.999997914989212 | SEMA5A/EXT1/IMPACT/ITGA4/SEMA5B/ESR1/PAK1/FGF | 11 | FALSE | FALSE |
| robust_up | BP | GO:0042254 | ribosome biogenesis | 21/1235 | 289/10880 | 0.99256656085286 | 0.999997914989212 | 0.999997914989212 | RPS27L/C1D/METTL18/ZCCHC4/POP5/NLE1/SIRT7/LYA | 21 | FALSE | FALSE |
| robust_up | BP | GO:0048675 | axon extension | 4/1235 | 88/10880 | 0.99258434342741 | 0.999997914989212 | 0.999997914989212 | SEMA5A/SEMA5B/PAK1/SEMA6C | 4 | FALSE | FALSE |
| robust_up | BP | GO:0070555 | response to interleukin-1 | 4/1235 | 88/10880 | 0.99258434342741 | 0.999997914989212 | 0.999997914989212 | GBP1/IL1RAP/CASP1/SNCA | 4 | FALSE | FALSE |
| robust_up | BP | GO:0099072 | regulation of postsynaptic membrane neurotransmitter [illegible] | 4/1235 | 88/10880 | 0.99258434342741 | 0.999997914989212 | 0.999997914989212 | NCDN/FRRS1L/CACNA2D2/DLG2 | 4 | FALSE | FALSE |
| robust_up | BP | GO:1903311 | regulation of mRNA metabolic process | 18/1235 | 256/10880 | 0.992590577408221 | 0.999997914989212 | 0.999997914989212 | HNRNPD/AGO1/CNOT3/C1QBP/RBM10/SRPK3/KHDRBS[illegible] | 18 | FALSE | FALSE |
| robust_up | BP | GO:0001837 | epithelial to mesenchymal transition | 8/1235 | 140/10880 | 0.992621178782939 | 0.999997914989212 | 0.999997914989212 | KLHL12/HPN/ADAM8/DACT3/PDCD6/MDK/RBX1/TBX5 | 8 | FALSE | FALSE |
| robust_up | BP | GO:0098876 | vesicle-mediated transport to the plasma membrane | 8/1235 | 140/10880 | 0.992621178782939 | 0.999997914989212 | 0.999997914989212 | KIF13A/SORL1/BBS2/VPS52/LYPLAL1/WASH6P/GGA3/ST | 8 | FALSE | FALSE |
| robust_up | BP | GO:0061564 | axon development | 27/1235 | 354/10880 | 0.992666110744061 | 0.999997914989212 | 0.999997914989212 | SEMA5A/EXT1/THY1/BRSK1/MAP6/TTC8/APLP1/ITGA4 | 27 | FALSE | FALSE |
| robust_up | BP | GO:0030316 | osteoclast differentiation | 3/1235 | 74/10880 | 0.992788793457178 | 0.999997914989212 | 0.999997914989212 | INPP5D/LRRC17/IFT80 | 3 | FALSE | FALSE |
| robust_up | BP | GO:0045912 | negative regulation of carbohydrate metabolic process | 1/1235 | 41/10880 | 0.992913944590992 | 0.999997914989212 | 0.999997914989212 | IER3 | 1 | FALSE | FALSE |
| robust_up | BP | GO:0043543 | protein acylation | 2/1235 | 59/10880 | 0.993106073943748 | 0.999997914989212 | 0.999997914989212 | ATAT1/NAA10 | 2 | FALSE | FALSE |
| robust_up | BP | GO:0140895 | cell surface toll-like receptor signaling pathway | 2/1235 | 59/10880 | 0.993106073943748 | 0.999997914989212 | 0.999997914989212 | OAS1/TRIL | 2 | FALSE | FALSE |
| robust_up | BP | GO:0071559 | response to transforming growth factor beta | 15/1235 | 224/10880 | 0.993312917064223 | 0.999997914989212 | 0.999997914989212 | MYOCD/PMEPA1/MXRA5/RASL11B/ASPN/HTRA1/PENK/ | 15 | FALSE | FALSE |
| robust_up | BP | GO:0009952 | anterior/posterior pattern specification | 6/1235 | 116/10880 | 0.993317818939817 | 0.999997914989212 | 0.999997914989212 | NLE1/ACVR2A/WLS/KDM2B/HES4/BHLHE41 | 6 | FALSE | FALSE |
| robust_up | BP | GO:0050878 | regulation of body fluid levels | 17/1235 | 247/10880 | 0.993467883191691 | 0.999997914989212 | 0.999997914989212 | TSPAN9/PAFAH2/HSPB1/PRKACB/EXT1/CCND1/DGKE/A[illegible] | 17 | FALSE | FALSE |

| set | ONTOLOGY | ID | Description | GeneRatio | BgRatio | pvalue | p.adjust | qvalue | geneID | Count | contains_NPPA | contains_NPPB |
|---|---|---|---|---|---|---|---|---|---|---|---|---|
| robust_up | BP | GO:0007623 | circadian rhythm | 9/1235 | 154/10880 | 0.993500813535588 | 0.999997914989212 | 0.999997914989212 | NR0B2/MAGED1/MAPK10/HNRNPD/HDAC3/PTGDS/CRY | 9 | FALSE | FALSE |
| robust_up | BP | GO:0006873 | intracellular monoatomic ion homeostasis | 26/1235 | 346/10880 | 0.993598176443181 | 0.999997914989212 | 0.999997914989212 | BAX/GRM1/SLC25A27/THY1/CXCL9/TNNI3/TMEM9/PTP | 26 | FALSE | FALSE |
| robust_up | BP | GO:0032435 | negative regulation of proteasomal ubiquitin-dependent | 1/1235 | 42/10880 | 0.993721332581593 | 0.999997914989212 | 0.999997914989212 | RBX1 | 1 | FALSE | FALSE |
| robust_up | BP | GO:0051452 | intracellular pH reduction | 1/1235 | 42/10880 | 0.993721332581593 | 0.999997914989212 | 0.999997914989212 | TMEM9 | 1 | FALSE | FALSE |
| robust_up | BP | GO:0070830 | bicellular tight junction assembly | 1/1235 | 42/10880 | 0.993721332581593 | 0.999997914989212 | 0.999997914989212 | NPHP1 | 1 | FALSE | FALSE |
| robust_up | BP | GO:0071985 | multivesicular body sorting pathway | 1/1235 | 42/10880 | 0.993721332581593 | 0.999997914989212 | 0.999997914989212 | LEPROTL1 | 1 | FALSE | FALSE |
| robust_up | BP | GO:0097120 | receptor localization to synapse | 2/1235 | 60/10880 | 0.993800829707159 | 0.999997914989212 | 0.999997914989212 | CACNA2D2/DLG2 | 2 | FALSE | FALSE |
| robust_up | BP | GO:0061640 | cytoskeleton-dependent cytokinesis | 4/1235 | 90/10880 | 0.993811004360061 | 0.999997914989212 | 0.999997914989212 | UNC119/STMN1/CNTROB/DCTN3 | 4 | FALSE | FALSE |
| robust_up | BP | GO:1901655 | cellular response to ketone | 4/1235 | 90/10880 | 0.993811004360061 | 0.999997914989212 | 0.999997914989212 | FECH/NR3C1/CASP9/SRD5A1 | 4 | FALSE | FALSE |
| robust_up | BP | GO:0010638 | positive regulation of organelle organization | 31/1235 | 400/10880 | 0.993826728589433 | 0.999997914989212 | 0.999997914989212 | SEMA5A/BAX/APOA1/FHOD3/FBXO4/PNKP/SLAIN1/EVL/ | 31 | FALSE | FALSE |
| robust_up | BP | GO:0007179 | transforming growth factor beta receptor signaling pat | 11/1235 | 179/10880 | 0.993915116704368 | 0.999997914989212 | 0.999997914989212 | MYOCD/PMEPA1/RASL11B/ASPN/HTRA1/DAND5/MEN1 | 11 | FALSE | FALSE |
| robust_up | BP | GO:0045785 | positive regulation of cell adhesion | 26/1235 | 347/10880 | 0.993916553501826 | 0.999997914989212 | 0.999997914989212 | HSD17B12/APOA1/THY1/SPN/COL16A1/ADAM8/ITGA4/ | 26 | FALSE | FALSE |
| robust_up | BP | GO:0000209 | protein polyubiquitination | 18/1235 | 260/10880 | 0.994118042675258 | 0.999997914989212 | 0.999997914989212 | FBXO4/UBE2L6/RNF170/TRIM22/DZIP3/PEX12/SESN2/C | 18 | FALSE | FALSE |
| robust_up | BP | GO:0090068 | positive regulation of cell cycle process | 10/1235 | 168/10880 | 0.994312631558327 | 0.999997914989212 | 0.999997914989212 | CCND1/MAD2L1/CDC25A/RHNO1/CCND2/CDC23/MTA3 | 10 | FALSE | FALSE |
| robust_up | BP | GO:0060341 | regulation of cellular localization | 33/1235 | 423/10880 | 0.994358929859954 | 0.999997914989212 | 0.999997914989212 | BAX/FRRS1L/MDFIC/SORL1/CAMK2B/VSNL1/DYNLL1/GB | 33 | FALSE | FALSE |
| robust_up | BP | GO:0007178 | cell surface receptor protein serine/threonine kinase si | 20/1235 | 283/10880 | 0.994362024164936 | 0.999997914989212 | 0.999997914989212 | MYOCD/SORL1/EXT1/PMEPA1/SFRP4/FZD1/RASL11B/AS | 20 | FALSE | FALSE |
| robust_up | BP | GO:0061138 | morphogenesis of a branching epithelium | 7/1235 | 131/10880 | 0.994367729153448 | 0.999997914989212 | 0.999997914989212 | EXT1/MAGED1/ESR1/PAK1/MDK/MKS1/FGF1 | 7 | FALSE | FALSE |
| robust_up | BP | GO:0001657 | ureteric bud development | 2/1235 | 61/10880 | 0.99442684776886 | 0.999997914989212 | 0.999997914989212 | MAGED1/FGF1 | 2 | FALSE | FALSE |
| robust_up | BP | GO:1903035 | negative regulation of response to wounding | 2/1235 | 61/10880 | 0.99442684776886 | 0.999997914989212 | 0.999997914989212 | MDK/PHLDB2 | 2 | FALSE | FALSE |
| robust_up | BP | GO:0014037 | Schwann cell differentiation | 1/1235 | 43/10880 | 0.994436792469186 | 0.999997914989212 | 0.999997914989212 | SOD1 | 1 | FALSE | FALSE |
| robust_up | BP | GO:0061045 | negative regulation of wound healing | 1/1235 | 43/10880 | 0.994436792469186 | 0.999997914989212 | 0.999997914989212 | PHLDB2 | 1 | FALSE | FALSE |
| robust_up | BP | GO:0090148 | membrane fission | 1/1235 | 43/10880 | 0.994436792469186 | 0.999997914989212 | 0.999997914989212 | TMCC1 | 1 | FALSE | FALSE |
| robust_up | BP | GO:1905314 | semi-lunar valve development | 1/1235 | 43/10880 | 0.994436792469186 | 0.999997914989212 | 0.999997914989212 | NPPA | 1 | TRUE | FALSE |
| robust_up | BP | GO:1905952 | regulation of lipid localization | 5/1235 | 105/10880 | 0.994455707650869 | 0.999997914989212 | 0.999997914989212 | APOA1/POMC/CRY2/ARV1/SCP2 | 5 | FALSE | FALSE |
| robust_up | BP | GO:0040013 | negative regulation of locomotion | 17/1235 | 250/10880 | 0.994531801078185 | 0.999997914989212 | 0.999997914989212 | SEMA5A/CCDC125/MYOCD/THY1/ARRDC3/GPR173/EVL/ | 17 | FALSE | FALSE |
| robust_up | BP | GO:0097581 | lamellipodium organization | 3/1235 | 77/10880 | 0.994613623182172 | 0.999997914989212 | 0.999997914989212 | FSCN1/KIT/ENPP2 | 3 | FALSE | FALSE |
| robust_up | BP | GO:0001667 | ameboidal-type cell migration | 12/1235 | 193/10880 | 0.994740302873495 | 0.999997914989212 | 0.999997914989212 | SEMA5A/PIP5K1A/ITGA4/SEMA5B/EVL/PAK1/C1QBP/HA | 12 | FALSE | FALSE |
| robust_up | BP | GO:0000302 | response to reactive oxygen species | 9/1235 | 157/10880 | 0.994774364712297 | 0.999997914989212 | 0.999997914989212 | NPPA/CBX8/PEX12/SOD1/SESN2/PRDX3/SOD3/CAMKK2 | 9 | TRUE | FALSE |
| robust_up | BP | GO:0070371 | ERK1 and ERK2 cascade | 13/1235 | 205/10880 | 0.994828642553482 | 0.999997914989212 | 0.999997914989212 | MTURN/GBP1/PTPRC/FGF1/EPHA7/INHBA/HAND2/PIN1 | 13 | FALSE | FALSE |
| robust_up | BP | GO:0071396 | cellular response to lipid | 34/1235 | 436/10880 | 0.994978882231782 | 0.999997914989212 | 0.999997914989212 | FECH/PABPN1/CXCL9/CMPK2/TRIM68/PRMT2/PMEPA1/ | 34 | FALSE | FALSE |
| robust_up | BP | GO:0072163 | mesonephric epithelium development | 2/1235 | 62/10880 | 0.994990765502335 | 0.999997914989212 | 0.999997914989212 | MAGED1/FGF1 | 2 | FALSE | FALSE |
| robust_up | BP | GO:0072164 | mesonephric tubule development | 2/1235 | 62/10880 | 0.994990765502335 | 0.999997914989212 | 0.999997914989212 | MAGED1/FGF1 | 2 | FALSE | FALSE |
| robust_up | BP | GO:1903829 | positive regulation of protein localization | 25/1235 | 340/10880 | 0.995004823621363 | 0.999997914989212 | 0.999997914989212 | VRK1/SORL1/BICD1/VSNL1/DYNLL1/NR0B2/EPB41/AD | 25 | FALSE | FALSE |
| robust_up | BP | GO:0006518 | peptide metabolic process | 1/1235 | 44/10880 | 0.995070783546103 | 0.999997914989212 | 0.999997914989212 | MME | 1 | FALSE | FALSE |
| robust_up | BP | GO:0030193 | regulation of blood coagulation | 1/1235 | 44/10880 | 0.995070783546103 | 0.999997914989212 | 0.999997914989212 | F3 | 1 | FALSE | FALSE |
| robust_up | BP | GO:0032506 | cytokinetic process | 1/1235 | 44/10880 | 0.995070783546103 | 0.999997914989212 | 0.999997914989212 | CNTROB | 1 | FALSE | FALSE |
| robust_up | BP | GO:0048009 | insulin-like growth factor receptor signaling pathway | 1/1235 | 44/10880 | 0.995070783546103 | 0.999997914989212 | 0.999997914989212 | ATXN1 | 1 | FALSE | FALSE |
| robust_up | BP | GO:0070542 | response to fatty acid | 1/1235 | 44/10880 | 0.995070783546103 | 0.999997914989212 | 0.999997914989212 | CCNB1 | 1 | FALSE | FALSE |
| robust_up | BP | GO:1900046 | regulation of hemostasis | 1/1235 | 44/10880 | 0.995070783546103 | 0.999997914989212 | 0.999997914989212 | F3 | 1 | FALSE | FALSE |
| robust_up | BP | GO:0000281 | mitotic cytokinesis | 3/1235 | 78/10880 | 0.995115634232661 | 0.999997914989212 | 0.999997914989212 | UNC119/STMN1/CNTROB | 3 | FALSE | FALSE |
| robust_up | BP | GO:0062014 | negative regulation of small molecule metabolic process | 3/1235 | 78/10880 | 0.995115634232661 | 0.999997914989212 | 0.999997914989212 | FMO4/IER3/SIRT4 | 3 | FALSE | FALSE |
| robust_up | BP | GO:0021915 | neural tube development | 7/1235 | 133/10880 | 0.995188124854602 | 0.999997914989212 | 0.999997914989212 | PRKACB/DACT1/MKS1/CBY1/KDM2B/CTHRC1/SPECC1L | 7 | FALSE | FALSE |
| robust_up | BP | GO:0006979 | response to oxidative stress | 24/1235 | 330/10880 | 0.995232142165199 | 0.999997914989212 | 0.999997914989212 | PYCR2/NPPA/CBX8/CYB5B/RAD52/PXDNL/PNKP/MSRB2 | 24 | TRUE | FALSE |
| robust_up | BP | GO:0051896 | regulation of phosphatidylinositol 3-kinase/protein kinas | 14/1235 | 218/10880 | 0.995262437769425 | 0.999997914989212 | 0.999997914989212 | SEMA5A/ADAM8/PIP5K1A/UNC5B/PDCD6/SIRT7/C1QBP | 14 | FALSE | FALSE |
| robust_up | BP | GO:0009611 | response to wounding | 31/1235 | 406/10880 | 0.995385305510672 | 0.999997914989212 | 0.999997914989212 | TSPAN9/PAFAH2/BAX/HSPB1/JAML/EXT1/DGKE/NMNAT | 31 | FALSE | FALSE |
| robust_up | BP | GO:0001823 | mesonephros development | 2/1235 | 63/10880 | 0.995498600639693 | 0.999997914989212 | 0.999997914989212 | MAGED1/FGF1 | 2 | FALSE | FALSE |
| robust_up | BP | GO:0002752 | cell surface pattern recognition receptor signaling path | 2/1235 | 63/10880 | 0.995498600639693 | 0.999997914989212 | 0.999997914989212 | OAS1/TRIL | 2 | FALSE | FALSE |
| robust_up | BP | GO:0021954 | central nervous system neuron development | 2/1235 | 63/10880 | 0.995498600639693 | 0.999997914989212 | 0.999997914989212 | HPRT1/UQCRQ | 2 | FALSE | FALSE |
| robust_up | BP | GO:1905954 | positive regulation of lipid localization | 2/1235 | 63/10880 | 0.995498600639693 | 0.999997914989212 | 0.999997914989212 | APOA1/SCP2 | 2 | FALSE | FALSE |
| robust_up | BP | GO:0008361 | regulation of cell size | 7/1235 | 134/10880 | 0.995554392040239 | 0.999997914989212 | 0.999997914989212 | SEMA5A/PAK1/ABCB8/EPHA7/SLC12A9/SEMA6C/LAMT | 7 | FALSE | FALSE |
| robust_up | BP | GO:0046890 | regulation of lipid biosynthetic process | 7/1235 | 134/10880 | 0.995554392040239 | 0.999997914989212 | 0.999997914989212 | CLCN2/FGF1/SIRT4/CCDC3/NR3C1/SCP2/CD74 | 7 | FALSE | FALSE |
| robust_up | BP | GO:0071560 | cellular response to transforming growth factor beta sti | 14/1235 | 219/10880 | 0.995557349454662 | 0.999997914989212 | 0.999997914989212 | MYOCD/PMEPA1/RASL11B/ASPN/HTRA1/PENK/DAND5/ | 14 | FALSE | FALSE |
| robust_up | BP | GO:0051056 | regulation of small GTPase mediated signal transduction | 17/1235 | 254/10880 | 0.995700425659329 | 0.999997914989212 | 0.999997914989212 | CCDC125/APOA1/RABL3/GARNL3/FGD1/STMN1/CYTH4/ | 17 | FALSE | FALSE |
| robust_up | BP | GO:0061136 | regulation of proteasomal protein catabolic process | 10/1235 | 172/10880 | 0.995720205240003 | 0.999997914989212 | 0.999997914989212 | GABARAPL2/SUMO1/RCHY1/OSBPL7/CLU/PSMD10/RBX | 10 | FALSE | FALSE |
| robust_up | BP | GO:0072006 | nephron development | 5/1235 | 108/10880 | 0.995723124733343 | 0.999997914989212 | 0.999997914989212 | EXT1/MAGED1/IRX3/FGF1/MEF2C | 5 | FALSE | FALSE |
| robust_up | BP | GO:0016072 | rRNA metabolic process | 16/1235 | 243/10880 | 0.995807296058336 | 0.999997914989212 | 0.999997914989212 | C1D/METTL18/ZCCHC4/POP5/SLFN13/SIRT7/LYAR/PEL | 16 | FALSE | FALSE |
| robust_up | BP | GO:0006006 | glucose metabolic process | 9/1235 | 160/10880 | 0.995809487979477 | 0.999997914989212 | 0.999997914989212 | ACADM/PFKL/OAS1/SLC25A11/GAPDH/SIRT7/SESN2/N | 9 | FALSE | FALSE |
| robust_up | BP | GO:0007219 | Notch signaling pathway | 7/1235 | 135/10880 | 0.995894010825549 | 0.999997914989212 | 0.999997914989212 | NR0B2/GAS2/NRIP2/NLE1/ZNF423/KIT/NKAP | 7 | FALSE | FALSE |
| robust_up | BP | GO:0043491 | phosphatidylinositol 3-kinase/protein kinase B signal tr | 17/1235 | 255/10880 | 0.995953660926558 | 0.999997914989212 | 0.999997914989212 | SEMA5A/ADAM8/PIP5K1A/UNC5B/PDCD6/SIRT7/C1QBP | 17 | FALSE | FALSE |
| robust_up | BP | GO:0016525 | negative regulation of angiogenesis | 3/1235 | 80/10880 | 0.995986991205331 | 0.999997914989212 | 0.999997914989212 | AGO1/GADD45A/PLK2 | 3 | FALSE | FALSE |
| robust_up | BP | GO:1901343 | negative regulation of vasculature development | 3/1235 | 80/10880 | 0.995986991205331 | 0.999997914989212 | 0.999997914989212 | AGO1/GADD45A/PLK2 | 3 | FALSE | FALSE |
| robust_up | BP | GO:2000181 | negative regulation of blood vessel morphogenesis | 3/1235 | 80/10880 | 0.995986991205331 | 0.999997914989212 | 0.999997914989212 | AGO1/GADD45A/PLK2 | 3 | FALSE | FALSE |

| set | ONTOLOGY | ID | Description | GeneRatio | BgRatio | pvalue | p.adjust | qvalue | geneID | Count | contains_NPPA | contains_NPPB |
|---|---|---|---|---|---|---|---|---|---|---|---|---|
| robust_up | BP | GO:0006402 | mRNA catabolic process | 14/1235 | 221/10880 | 0.996096219111934 | 0.999997914989212 | 0.999997914989212 | LSM7/AGO4/HNRNPD/AGO1/CNOT3/RBM10/LSM4/RBX | 14 | FALSE | FALSE |
| robust_up | BP | GO:0051055 | negative regulation of lipid biosynthetic process | 1/1235 | 46/10880 | 0.996130385691842 | 0.999997914989212 | 0.999997914989212 | CCDC3 | 1 | FALSE | FALSE |
| robust_up | BP | GO:0072132 | mesenchyme morphogenesis | 1/1235 | 46/10880 | 0.996130385691842 | 0.999997914989212 | 0.999997914989212 | MDM4 | 1 | FALSE | FALSE |
| robust_up | BP | GO:0007015 | actin filament organization | 26/1235 | 356/10880 | 0.996190649136283 | 0.999997914989212 | 0.999997914989212 | SEMA5A/MYO1F/APOA1/FHOD3/SH3D21/TTC8/GAS2/R | 26 | FALSE | FALSE |
| robust_up | BP | GO:0006909 | phagocytosis | 10/1235 | 174/10880 | 0.99629366270041 | 0.999997914989212 | 0.999997914989212 | APOA1/PIP5K1A/VIPAS39/PTPRC/CLCN2/BIN2/PAK1/LY | 10 | FALSE | FALSE |
| robust_up | BP | GO:0035282 | segmentation | 2/1235 | 65/10880 | 0.996367321420808 | 0.999997914989212 | 0.999997914989212 | NLE1/IRX3 | 2 | FALSE | FALSE |
| robust_up | BP | GO:0071216 | cellular response to biotic stimulus | 9/1235 | 162/10880 | 0.99638814548393 | 0.999997914989212 | 0.999997914989212 | PABPN1/CXCL9/CMPK2/B2M/CASP1/MEF2C/CARD8/HM | 9 | FALSE | FALSE |
| robust_up | BP | GO:0043009 | chordate embryonic development | 39/1235 | 496/10880 | 0.996457614520511 | 0.999997914989212 | 0.999997914989212 | PRKACB/EXT1/IRX5/KLHL12/TTLL1/PRDM1/SF3B6/PS | 39 | FALSE | FALSE |
| robust_up | BP | GO:0022407 | regulation of cell-cell adhesion | 23/1235 | 325/10880 | 0.996558132710851 | 0.999997914989212 | 0.999997914989212 | APOA1/THY1/SPN/ADAM8/ITGA4/PTPRC/TSPAN32/MD | 23 | FALSE | FALSE |
| robust_up | BP | GO:0030837 | negative regulation of actin filament polymerization | 1/1235 | 47/10880 | 0.99657149457781 | 0.999997914989212 | 0.999997914989212 | SSH3 | 1 | FALSE | FALSE |
| robust_up | BP | GO:0050818 | regulation of coagulation | 1/1235 | 47/10880 | 0.99657149457781 | 0.999997914989212 | 0.999997914989212 | F3 | 1 | FALSE | FALSE |
| robust_up | BP | GO:1903573 | negative regulation of response to endoplasmic reticulu | 1/1235 | 47/10880 | 0.99657149457781 | 0.999997914989212 | 0.999997914989212 | CLU | 1 | FALSE | FALSE |
| robust_up | BP | GO:0061041 | regulation of wound healing | 3/1235 | 82/10880 | 0.996706424238986 | 0.999997914989212 | 0.999997914989212 | SMOC2/F3/PHLDB2 | 3 | FALSE | FALSE |
| robust_up | BP | GO:0003158 | endothelium development | 5/1235 | 111/10880 | 0.996709750649092 | 0.999997914989212 | 0.999997914989212 | EDF1/FZD1/ITGAX/FGF1/FZD2 | 5 | FALSE | FALSE |
| robust_up | BP | GO:0034976 | response to endoplasmic reticulum stress | 16/1235 | 247/10880 | 0.996733146000956 | 0.999997914989212 | 0.999997914989212 | SCAMP5/BAX/CCND1/BBS10/CLU/SESN2/CDK5RAP3/BA | 16 | FALSE | FALSE |
| robust_up | BP | GO:0015908 | fatty acid transport | 2/1235 | 66/10880 | 0.996737617267887 | 0.999997914989212 | 0.999997914989212 | SLCO2B1/RBP7 | 2 | FALSE | FALSE |
| robust_up | BP | GO:0021953 | central nervous system neuron differentiation | 7/1235 | 138/10880 | 0.996770666963318 | 0.999997914989212 | 0.999997914989212 | HPRT1/BRSK1/TTLL1/FZD1/B2M/INHBA/UQCRQ | 7 | FALSE | FALSE |
| robust_up | BP | GO:0008285 | negative regulation of cell population proliferation | 38/1235 | 488/10880 | 0.996846226910287 | 0.999997914989212 | 0.999997914989212 | BAX/MYOCD/ZNF268/SPN/HPN/MAGED1/FBXO4/INPP5 | 38 | FALSE | FALSE |
| robust_up | BP | GO:0016601 | Rac protein signal transduction | 1/1235 | 48/10880 | 0.996962356222452 | 0.999997914989212 | 0.999997914989212 | DOCK7 | 1 | FALSE | FALSE |
| robust_up | BP | GO:0031663 | lipopolysaccharide-mediated signaling pathway | 1/1235 | 48/10880 | 0.996962356222452 | 0.999997914989212 | 0.999997914989212 | CARD8 | 1 | FALSE | FALSE |
| robust_up | BP | GO:0045010 | actin nucleation | 1/1235 | 48/10880 | 0.996962356222452 | 0.999997914989212 | 0.999997914989212 | WASH6P | 1 | FALSE | FALSE |
| robust_up | BP | GO:1903034 | regulation of response to wounding | 5/1235 | 112/10880 | 0.996986921309356 | 0.999997914989212 | 0.999997914989212 | SMOC2/MDK/F3/PHLDB2/PTN | 5 | FALSE | FALSE |
| robust_up | BP | GO:0031507 | heterochromatin formation | 4/1235 | 98/10880 | 0.99703385000995 | 0.999997914989212 | 0.999997914989212 | SMYD5/HDAC3/MAEL/MIS18A | 4 | FALSE | FALSE |
| robust_up | BP | GO:0043161 | proteasome-mediated ubiquitin-dependent protein cata | 33/1235 | 438/10880 | 0.997275924782001 | 0.999997914989212 | 0.999997914989212 | PCBP2/KLHL12/CRBN/KLHL6/FBXO4/PSMB4/RNF170/SU | 33 | FALSE | FALSE |
| robust_up | BP | GO:0071331 | cellular response to hexose stimulus | 4/1235 | 99/10880 | 0.997297871184153 | 0.999997914989212 | 0.999997914989212 | VSNL1/DYNLL1/GPR27/SLC26A6 | 4 | FALSE | FALSE |
| robust_up | BP | GO:0002011 | morphogenesis of an epithelial sheet | 1/1235 | 49/10880 | 0.997308690238817 | 0.999997914989212 | 0.999997914989212 | PHLDB2 | 1 | FALSE | FALSE |
| robust_up | BP | GO:0061053 | somite development | 1/1235 | 49/10880 | 0.997308690238817 | 0.999997914989212 | 0.999997914989212 | NLE1 | 1 | FALSE | FALSE |
| robust_up | BP | GO:0007420 | brain development | 37/1235 | 481/10880 | 0.997335193373067 | 0.999997914989212 | 0.999997914989212 | SEMA5A/BAX/EXT1/HPRT1/TTLL1/DPCD/BBS2/TTC8/D | 37 | FALSE | FALSE |
| robust_up | BP | GO:1903051 | negative regulation of proteolysis involved in protein ca | 2/1235 | 68/10880 | 0.997370348170101 | 0.999997914989212 | 0.999997914989212 | GABARAPL2/RBX1 | 2 | FALSE | FALSE |
| robust_up | BP | GO:1905477 | positive regulation of protein localization to membrane | 2/1235 | 68/10880 | 0.997370348170101 | 0.999997914989212 | 0.999997914989212 | CNPY4/CIB1 | 2 | FALSE | FALSE |
| robust_up | BP | GO:0045598 | regulation of fat cell differentiation | 4/1235 | 100/10880 | 0.99753905437985 | 0.999997914989212 | 0.999997914989212 | CCDC85B/ATAT1/NAPEPLD/CCDC3 | 4 | FALSE | FALSE |
| robust_up | BP | GO:0071326 | cellular response to monosaccharide stimulus | 4/1235 | 100/10880 | 0.99753905437985 | 0.999997914989212 | 0.999997914989212 | VSNL1/DYNLL1/GPR27/SLC26A6 | 4 | FALSE | FALSE |
| robust_up | BP | GO:2000146 | negative regulation of cell motility | 15/1235 | 240/10880 | 0.997571896933546 | 0.999997914989212 | 0.999997914989212 | CCDC125/MYOCD/THY1/GPR173/EVL/FRMD5/GADD45A | 15 | FALSE | FALSE |
| robust_up | BP | GO:0043297 | apical junction assembly | 1/1235 | 50/10880 | 0.997615565647834 | 0.999997914989212 | 0.999997914989212 | NPHP1 | 1 | FALSE | FALSE |
| robust_up | BP | GO:0061035 | regulation of cartilage development | 1/1235 | 50/10880 | 0.997615565647834 | 0.999997914989212 | 0.999997914989212 | MDK | 1 | FALSE | FALSE |
| robust_up | BP | GO:0009895 | negative regulation of catabolic process | 20/1235 | 298/10880 | 0.997637189276702 | 0.999997914989212 | 0.999997914989212 | ZCCHC17/SORL1/STK38L/NMNAT1/GABARAPL2/ATRAID | 20 | FALSE | FALSE |
| robust_up | BP | GO:0017157 | regulation of exocytosis | 5/1235 | 115/10880 | 0.997689931579535 | 0.999997914989212 | 0.999997914989212 | SCAMP5/CADPS/VSNL1/RAB2B/SNCA | 5 | FALSE | FALSE |
| robust_up | BP | GO:0032956 | regulation of actin cytoskeleton organization | 18/1235 | 276/10880 | 0.997749580023882 | 0.999997914989212 | 0.999997914989212 | JAM3/SEMA5A/APOA1/FHOD3/TTC8/RHOBTB1/WASH6[illegible] | 18 | FALSE | FALSE |
| robust_up | BP | GO:0051897 | positive regulation of phosphatidylinositol 3-kinase/prot | 8/1235 | 156/10880 | 0.997837364521615 | 0.999997914989212 | 0.999997914989212 | SEMA5A/ADAM8/UNC5B/C1QBP/SESN2/FGFR3/KIT/SPE | 8 | FALSE | FALSE |
| robust_up | BP | GO:0006470 | protein dephosphorylation | 2/1235 | 70/10880 | 0.997881938451689 | 0.999997914989212 | 0.999997914989212 | PPP2R2A/PTPRC | 2 | FALSE | FALSE |
| robust_up | BP | GO:0008064 | regulation of actin polymerization or depolymerization | 5/1235 | 117/10880 | 0.998067540989592 | 0.999997914989212 | 0.999997914989212 | SEMA5A/EVL/SSH3/BIN1/SPECC1L | 5 | FALSE | FALSE |
| robust_up | BP | GO:0001656 | metanephros development | 1/1235 | 52/10880 | 0.998128399067609 | 0.999997914989212 | 0.999997914989212 | IRX3 | 1 | FALSE | FALSE |
| robust_up | BP | GO:0008347 | glial cell migration | 1/1235 | 52/10880 | 0.998128399067609 | 0.999997914989212 | 0.999997914989212 | MBOAT7 | 1 | FALSE | FALSE |
| robust_up | BP | GO:0030490 | maturation of SSU-rRNA | 1/1235 | 52/10880 | 0.998128399067609 | 0.999997914989212 | 0.999997914989212 | GTF2H5 | 1 | FALSE | FALSE |
| robust_up | BP | GO:0030832 | regulation of actin filament length | 5/1235 | 118/10880 | 0.998233226093266 | 0.999997914989212 | 0.999997914989212 | SEMA5A/EVL/SSH3/BIN1/SPECC1L | 5 | FALSE | FALSE |
| robust_up | BP | GO:0048193 | Golgi vesicle transport | 18/1235 | 280/10880 | 0.99824575789188 | 0.999997914989212 | 0.999997914989212 | KIF13A/SORL1/LMAN2L/TMED4/TRAPPC2/KLHL12/COPZ | 18 | FALSE | FALSE |
| robust_up | BP | GO:0045765 | regulation of angiogenesis | 13/1235 | 222/10880 | 0.998358169089022 | 0.999997914989212 | 0.999997914989212 | SEMA5A/HSPB1/SMOC2/ITGAX/PDCD6/AGO1/MDK/F3/ | 13 | FALSE | FALSE |
| robust_up | BP | GO:0008286 | insulin receptor signaling pathway | 4/1235 | 105/10880 | 0.998463985287323 | 0.999997914989212 | 0.999997914989212 | SORL1/PAK1/RBX1/PIP4K2B | 4 | FALSE | FALSE |
| robust_up | BP | GO:0034504 | protein localization to nucleus | 19/1235 | 295/10880 | 0.998586569928822 | 0.999997914989212 | 0.999997914989212 | MDFIC/RANBP17/MAGED1/FBXO4/PKIA/SUMO1/LIMK2/ | 19 | FALSE | FALSE |
| robust_up | BP | GO:0071322 | cellular response to carbohydrate stimulus | 4/1235 | 106/10880 | 0.998603214628162 | 0.999997914989212 | 0.999997914989212 | VSNL1/DYNLL1/GPR27/SLC26A6 | 4 | FALSE | FALSE |
| robust_up | BP | GO:0045446 | endothelial cell differentiation | 3/1235 | 91/10880 | 0.998662493759547 | 0.999997914989212 | 0.999997914989212 | EDF1/FZD1/FZD2 | 3 | FALSE | FALSE |
| robust_up | BP | GO:0016236 | macroautophagy | 24/1235 | 354/10880 | 0.998753954417006 | 0.999997914989212 | 0.999997914989212 | GABARAPL2/USP30/PEX12/GAPDH/UCHL1/FUNDC1/SES | 24 | FALSE | FALSE |
| robust_up | BP | GO:1901342 | regulation of vasculature development | 13/1235 | 227/10880 | 0.998843793879004 | 0.999997914989212 | 0.999997914989212 | SEMA5A/HSPB1/SMOC2/ITGAX/PDCD6/AGO1/MDK/F3/ | 13 | FALSE | FALSE |
| robust_up | BP | GO:0042060 | wound healing | 20/1235 | 310/10880 | 0.998861151644438 | 0.999997914989212 | 0.999997914989212 | TSPAN9/PAFAH2/HSPB1/JAML/EXT1/DGKE/SMOC2/TSP[illegible] | 20 | FALSE | FALSE |
| robust_up | BP | GO:2000058 | regulation of ubiquitin-dependent protein catabolic proc | 7/1235 | 151/10880 | 0.998891478746244 | 0.999997914989212 | 0.999997914989212 | SUMO1/RCHY1/CLU/PSMD10/RBX1/DNAJB2/ZNF418 | 7 | FALSE | FALSE |
| robust_up | BP | GO:0030855 | epithelial cell differentiation | 29/1235 | 412/10880 | 0.998907880727629 | 0.999997914989212 | 0.999997914989212 | ANXA7/EXT1/CCND1/DNPH1/TTC8/PRDM1/EDF1/PIP5K[illegible] | 29 | FALSE | FALSE |
| robust_up | BP | GO:0045861 | negative regulation of proteolysis | 4/1235 | 109/10880 | 0.998951146039928 | 0.999997914989212 | 0.999997914989212 | GABARAPL2/GAPDH/SIRT4/RBX1 | 4 | FALSE | FALSE |
| robust_up | BP | GO:2000059 | negative regulation of ubiquitin-dependent protein catal | 1/1235 | 57/10880 | 0.998978607677714 | 0.999997914989212 | 0.999997914989212 | RBX1 | 1 | FALSE | FALSE |
| robust_up | BP | GO:1903050 | regulation of proteolysis involved in protein catabolic pr | 11/1235 | 204/10880 | 0.998981601360127 | 0.999997914989212 | 0.999997914989212 | GABARAPL2/SUMO1/RCHY1/OSBPL7/CLU/PSMD10/CDK | 11 | FALSE | FALSE |
| robust_up | BP | GO:0006672 | ceramide metabolic process | 2/1235 | 77/10880 | 0.999012021704826 | 0.999997914989212 | 0.999997914989212 | B4GALNT1/CASP1 | 2 | FALSE | FALSE |
| robust_up | BP | GO:0002088 | lens development in camera-type eye | 1/1235 | 58/10880 | 0.999095157573124 | 0.999997914989212 | 0.999997914989212 | SLITRK6 | 1 | FALSE | FALSE |
| robust_up | BP | GO:0051057 | positive regulation of small GTPase mediated signal tran | 1/1235 | 58/10880 | 0.999095157573124 | 0.999997914989212 | 0.999997914989212 | APOA1 | 1 | FALSE | FALSE |

| set | ONTOLOGY | ID | Description | GeneRatio | BgRatio | pvalue | p.adjust | qvalue | geneID | Count | contains_NPPA | contains_NPPB |
|---|---|---|---|---|---|---|---|---|---|---|---|---|
| robust_up | BP | GO:0071333 | cellular response to glucose stimulus | 3/1235 | 96/10880 | 0.999195520289426 | 0.999997914989212 | 0.999997914989212 | VSNL1/DYNLL1/GPR27 | 3 | FALSE | FALSE |
| robust_up | BP | GO:0048514 | blood vessel morphogenesis | 35/1235 | 486/10880 | 0.999299564429034 | 0.999997914989212 | 0.999997914989212 | JAM3/HDAC9/SEMA5A/BAX/HSPB1/MYOCD/THY1/TNNI | 35 | FALSE | FALSE |
| robust_up | BP | GO:0045444 | fat cell differentiation | 9/1235 | 186/10880 | 0.999440171614649 | 0.999997914989212 | 0.999997914989212 | RGS2/CCND1/CCDC85B/BBS2/TTC8/ATAT1/NAPEPLD/CE | 9 | FALSE | FALSE |
| robust_up | BP | GO:0030162 | regulation of proteolysis | 19/1235 | 310/10880 | 0.999457381374422 | 0.999997914989212 | 0.999997914989212 | PRKACB/HPN/ADAM8/GABARAPL2/SUMO1/RCHY1/GAP | 19 | FALSE | FALSE |
| robust_up | BP | GO:0036503 | ERAD pathway | 3/1235 | 101/10880 | 0.999518488352398 | 0.999997914989212 | 0.999997914989212 | DNAJB2/FOXRED2/UBQLN2 | 3 | FALSE | FALSE |
| robust_up | BP | GO:0008154 | actin polymerization or depolymerization | 6/1235 | 147/10880 | 0.999529478831423 | 0.999997914989212 | 0.999997914989212 | SEMA5A/MSRB2/EVL/SSH3/BIN1/SPECC1L | 6 | FALSE | FALSE |
| robust_up | BP | GO:0044788 | host-mediated perturbation of viral process | 1/1235 | 64/10880 | 0.999562733133986 | 0.999997914989212 | 0.999997914989212 | HPN | 1 | FALSE | FALSE |
| robust_up | BP | GO:0030833 | regulation of actin filament polymerization | 3/1235 | 102/10880 | 0.999565704000447 | 0.999997914989212 | 0.999997914989212 | EVL/SSH3/BIN1 | 3 | FALSE | FALSE |
| robust_up | BP | GO:0042274 | ribosomal small subunit biogenesis | 3/1235 | 102/10880 | 0.999565704000447 | 0.999997914989212 | 0.999997914989212 | RPS27L/SURF6/GTF2H5 | 3 | FALSE | FALSE |
| robust_up | BP | GO:0016050 | vesicle organization | 19/1235 | 314/10880 | 0.999582684273205 | 0.999997914989212 | 0.999997914989212 | KIF13A/TYRP1/TRAPPC2/TMCC1/KLHL12/AP3M2/BLOC1 | 19 | FALSE | FALSE |
| robust_up | BP | GO:0032970 | regulation of actin filament-based process | 19/1235 | 315/10880 | 0.999609377626241 | 0.999997914989212 | 0.999997914989212 | JAM3/SEMA5A/APOA1/FHOD3/TTC8/RHOBTB1/SUMO1/ | 19 | FALSE | FALSE |
| robust_up | BP | GO:0030336 | negative regulation of cell migration | 12/1235 | 230/10880 | 0.999626933768799 | 0.999997914989212 | 0.999997914989212 | MYOCD/THY1/GPR173/EVL/GADD45A/TP53INP1/PHLDB | 12 | FALSE | FALSE |
| robust_up | BP | GO:0007032 | endosome organization | 2/1235 | 87/10880 | 0.999671799581077 | 0.999997914989212 | 0.999997914989212 | TMCC1/TMEM9 | 2 | FALSE | FALSE |
| robust_up | BP | GO:0007264 | small GTPase-mediated signal transduction | 27/1235 | 412/10880 | 0.999699599935493 | 0.999997914989212 | 0.999997914989212 | CCDC125/APOA1/RABL3/RHOBTB1/GARNL3/RAPGEF6/F | 27 | FALSE | FALSE |
| robust_up | BP | GO:0030041 | actin filament polymerization | 4/1235 | 123/10880 | 0.999731502731118 | 0.999997914989212 | 0.999997914989212 | MSRB2/EVL/SSH3/BIN1 | 4 | FALSE | FALSE |
| robust_up | BP | GO:0030856 | regulation of epithelial cell differentiation | 2/1235 | 90/10880 | 0.999764786335637 | 0.999997914989212 | 0.999997914989212 | CCND1/SFRP4 | 2 | FALSE | FALSE |
| robust_up | BP | GO:0007169 | cell surface receptor protein tyrosine kinase signaling p | 33/1235 | 486/10880 | 0.999792626682605 | 0.999997914989212 | 0.999997914989212 | TSPAN9/HSPB1/MYOCD/SORL1/EXT1/NPPA/COL4A5/LE[illegible] | 33 | TRUE | FALSE |
| robust_up | BP | GO:0001525 | angiogenesis | 27/1235 | 419/10880 | 0.99980347808478 | 0.999997914989212 | 0.999997914989212 | JAM3/HDAC9/SEMA5A/HSPB1/THY1/ADAM8/TYMP/UN | 27 | FALSE | FALSE |
| robust_up | BP | GO:0001678 | intracellular glucose homeostasis | 3/1235 | 111/10880 | 0.999829747610848 | 0.999997914989212 | 0.999997914989212 | VSNL1/DYNLL1/GPR27 | 3 | FALSE | FALSE |
| robust_up | BP | GO:1903305 | regulation of regulated secretory pathway | 1/1235 | 73/10880 | 0.999853223139937 | 0.999997914989212 | 0.999997914989212 | SCAMP5 | 1 | FALSE | FALSE |
| robust_up | BP | GO:0033500 | carbohydrate homeostasis | 7/1235 | 176/10880 | 0.999873161948509 | 0.999997914989212 | 0.999997914989212 | VSNL1/DYNLL1/OAS1/SESN2/POMC/CRY2/GPR27 | 7 | FALSE | FALSE |
| robust_up | BP | GO:0042593 | glucose homeostasis | 7/1235 | 176/10880 | 0.999873161948509 | 0.999997914989212 | 0.999997914989212 | VSNL1/DYNLL1/OAS1/SESN2/POMC/CRY2/GPR27 | 7 | FALSE | FALSE |
| robust_up | BP | GO:0071375 | cellular response to peptide hormone stimulus | 13/1235 | 257/10880 | 0.999873798017214 | 0.999997914989212 | 0.999997914989212 | HDAC9/SORL1/NPPA/LEPROTL1/GPR173/PAK1/CYP11A1 | 13 | TRUE | FALSE |
| robust_up | BP | GO:0038127 | ERBB signaling pathway | 3/1235 | 114/10880 | 0.999875750261021 | 0.999997914989212 | 0.999997914989212 | NPPA/IFI6/LGMN | 3 | TRUE | FALSE |
| robust_up | BP | GO:0060627 | regulation of vesicle-mediated transport | 24/1235 | 394/10880 | 0.999894284519555 | 0.999997914989212 | 0.999997914989212 | SCAMP5/NCDN/CADPS/UNC119/SORL1/APOA1/BICD1/V | 24 | FALSE | FALSE |
| robust_up | BP | GO:0090066 | regulation of anatomical structure size | 21/1235 | 359/10880 | 0.9998985677924 | 0.999997914989212 | 0.999997914989212 | SEMA5A/EXT1/RGS2/NPPA/BBS2/ITGA4/NOS1/APLN/EV | 21 | TRUE | FALSE |
| robust_up | BP | GO:0043434 | response to peptide hormone | 19/1235 | 335/10880 | 0.999899650859753 | 0.999997914989212 | 0.999997914989212 | HDAC9/SORL1/NPPA/STAT4/LEPROTL1/GPR173/PAK1/S | 19 | TRUE | FALSE |
| robust_up | BP | GO:0032870 | cellular response to hormone stimulus | 33/1235 | 500/10880 | 0.999908275039844 | 0.999997914989212 | 0.999997914989212 | HDAC9/SORL1/NPPA/FECH/BBS2/LEPROTL1/GPR22/TRI | 33 | TRUE | FALSE |
| robust_up | BP | GO:0032868 | response to insulin | 9/1235 | 208/10880 | 0.999909481235408 | 0.999997914989212 | 0.999997914989212 | HDAC9/SORL1/NPPA/PAK1/SESN2/CRY2/RBX1/PIP4K2B | 9 | TRUE | FALSE |
| robust_up | BP | GO:0007173 | epidermal growth factor receptor signaling pathway | 2/1235 | 101/10880 | 0.999931251913077 | 0.999997914989212 | 0.999997914989212 | NPPA/IFI6 | 2 | TRUE | FALSE |
| robust_up | BP | GO:0032869 | cellular response to insulin stimulus | 6/1235 | 169/10880 | 0.999937331156883 | 0.999997914989212 | 0.999997914989212 | HDAC9/SORL1/PAK1/RBX1/PIP4K2B/SRD5A1 | 6 | FALSE | FALSE |
| robust_up | BP | GO:0010256 | endomembrane system organization | 31/1235 | 488/10880 | 0.999952370337411 | 0.999997914989212 | 0.999997914989212 | EMC2/VRK1/TMED4/TMCC1/WDR83OS/TJAP1/TMEM9/ | 31 | FALSE | FALSE |
| robust_up | BP | GO:0016197 | endosomal transport | 12/1235 | 257/10880 | 0.999954877461247 | 0.999997914989212 | 0.999997914989212 | CLTCL1/SORL1/TMCC1/TBC1D17/RASSF9/LEPROTL1/VP | 12 | FALSE | FALSE |
| robust_up | BP | GO:0055082 | intracellular chemical homeostasis | 29/1235 | 476/10880 | 0.999976590936101 | 0.999997914989212 | 0.999997914989212 | BAX/GRM1/SLC25A27/THY1/VSNL1/CXCL9/DYNLL1/TN | 29 | FALSE | FALSE |
| robust_up | BP | GO:0032535 | regulation of cellular component size | 12/1235 | 268/10880 | 0.99998160069493 | 0.999997914989212 | 0.999997914989212 | SEMA5A/EVL/BORCS7/PAK1/ABCB8/EPHA7/SLC12A9/SS | 12 | FALSE | FALSE |
| robust_up | BP | GO:0002064 | epithelial cell development | 3/1235 | 152/10880 | 0.999997914989212 | 0.999997914989212 | 0.999997914989212 | PRDM1/ESR1/TMEM79 | 3 | FALSE | FALSE |
| robust_up | CC | GO:0005581 | collagen trimer | 15/1304 | 58/11342 | 0.0018493688090843 | 0.350350224201774 | 0.350226469265638 | COLQ/COL4A5/COL16A1/COL24A1/C1QTNF2/COL21A1/ | 15 | FALSE | FALSE |
| robust_up | CC | GO:0019866 | organelle inner membrane | 72/1304 | 454/11342 | 0.0026648945102724 | 0.350350224201774 | 0.350226469265638 | ATPAF1/SFXN5/TMEM242/SLC25A27/COX7A2L/MRPS21 | 72 | FALSE | FALSE |
| robust_up | CC | GO:0098644 | complex of collagen trimers | 8/1304 | 23/11342 | 0.002993296048106 | 0.350350224201774 | 0.350226469265638 | COL4A5/COL16A1/COL7A1/COL4A6/COL9A3/COL9A1/C | 8 | FALSE | FALSE |
| robust_up | CC | GO:0005743 | mitochondrial inner membrane | 66/1304 | 413/11342 | 0.0032686793480867 | 0.350350224201774 | 0.350226469265638 | ATPAF1/SFXN5/TMEM242/SLC25A27/COX7A2L/MRPS2 | 66 | FALSE | FALSE |
| robust_up | CC | GO:0005782 | peroxisomal matrix | 11/1304 | 39/11342 | 0.0035270156798836 | 0.350350224201774 | 0.350226469265638 | DDO/TYSND1/EHHADH/CRAT/ACAA1/ECI2/POMC/ACOX | 11 | FALSE | FALSE |
| robust_up | CC | GO:0031907 | microbody lumen | 11/1304 | 39/11342 | 0.0035270156798836 | 0.350350224201774 | 0.350226469265638 | DDO/TYSND1/EHHADH/CRAT/ACAA1/ECI2/POMC/ACOX | 11 | FALSE | FALSE |
| robust_up | CC | GO:0005665 | RNA polymerase II, core complex | 6/1304 | 15/11342 | 0.004556649079707 | 0.387966121643626 | 0.387829079566041 | TUFT1/POLR2L/MYZAP/POLR2G/POLR2F/POLR2I | 6 | FALSE | FALSE |
| robust_up | CC | GO:0005777 | peroxisome | 22/1304 | 112/11342 | 0.0080436913719646 | 0.490521866227431 | 0.49034859817154 | DDO/TYSND1/EHHADH/PEX19/CRAT/PEX1/ACSL6/USP30 | 22 | FALSE | FALSE |
| robust_up | CC | GO:0042579 | microbody | 22/1304 | 112/11342 | 0.0080436913719646 | 0.490521866227431 | 0.49034859817154 | DDO/TYSND1/EHHADH/PEX19/CRAT/PEX1/ACSL6/USP30 | 22 | FALSE | FALSE |
| robust_up | CC | GO:0035869 | ciliary transition zone | 13/1304 | 55/11342 | 0.0082302326548226 | 0.490521866227431 | 0.49034859817154 | TTC8/TMEM231/DYNC2LI1/NPHP1/PCDHB15/CETN2/M[illegible] | 13 | FALSE | FALSE |
| robust_up | CC | GO:0000812 | Swr1 complex | 5/1304 | 13/11342 | 0.0116101024930199 | 0.576635090486654 | 0.576431404478005 | ANP32E/RUVBL1/ACTR6/DMAP1/ZNHIT1 | 5 | FALSE | FALSE |
| robust_up | CC | GO:0043194 | axon initial segment | 5/1304 | 13/11342 | 0.0116101024930199 | 0.576635090486654 | 0.576431404478005 | SCN2B/CLCN2/KCNA4/NAV1/BIN1 | 5 | FALSE | FALSE |
| robust_up | CC | GO:0016010 | dystrophin-associated glycoprotein complex | 5/1304 | 14/11342 | 0.0163794313535366 | 0.729223124410363 | 0.728965539414103 | SNTB1/PGM5/SSPN/SGCG/SGCA | 5 | FALSE | FALSE |
| robust_up | CC | GO:0030964 | NADH dehydrogenase complex | 10/1304 | 42/11342 | 0.0183529309834823 | 0.729223124410363 | 0.728965539414103 | NDUFB8/NDUFV3/NDUFB5/MT-ND4L/NDUFB1/NDUFA8 | 10 | FALSE | FALSE |
| robust_up | CC | GO:0045271 | respiratory chain complex I | 10/1304 | 42/11342 | 0.0183529309834823 | 0.729223124410363 | 0.728965539414103 | NDUFB8/NDUFV3/NDUFB5/MT-ND4L/NDUFB1/NDUFA8 | 10 | FALSE | FALSE |
| robust_up | CC | GO:0005814 | centriole | 23/1304 | 129/11342 | 0.0211431453695286 | 0.754459247183472 | 0.75419274797924 | PARP3/CEP41/KIAA0753/IFT43/CETN2/GLE1/KIF24/MK | 23 | FALSE | FALSE |
| robust_up | CC | GO:0090665 | glycoprotein complex | 5/1304 | 15/11342 | 0.0222908224904514 | 0.754459247183472 | 0.75419274797924 | SNTB1/PGM5/SSPN/SGCG/SGCA | 5 | FALSE | FALSE |
| robust_up | CC | GO:0005741 | mitochondrial outer membrane | 32/1304 | 195/11342 | 0.0237991453507939 | 0.754459247183472 | 0.75419274797924 | NLRX1/BAX/VDAC3/CYB5B/ARMCX6/ACSL6/USP30/APO | 32 | FALSE | FALSE |
| robust_up | CC | GO:0097346 | INO80-type complex | 7/1304 | 26/11342 | 0.0240515531820235 | 0.754459247183472 | 0.75419274797924 | ANP32E/RUVBL1/ACTR6/TFPT/INO80C/DMAP1/ZNHIT1 | 7 | FALSE | FALSE |
| robust_up | CC | GO:0097731 | 9+0 non-motile cilium | 14/1304 | 70/11342 | 0.0264884997026315 | 0.78935729113842 | 0.789078464825761 | DYNLL2/TTC8/NPHP1/CIB2/PCDHB15/CETN2/NAPEPLD/[illegible] | 14 | FALSE | FALSE |
| robust_up | CC | GO:0005614 | interstitial matrix | 5/1304 | 17/11342 | 0.0378514114246554 | 0.952178182434335 | 0.951841842560639 | COL16A1/COL9A3/COL9A1/KAZALD1/COL14A1 | 5 | FALSE | FALSE |
| robust_up | CC | GO:0036038 | MKS complex | 4/1304 | 12/11342 | 0.0403843947975845 | 0.952178182434335 | 0.951841842560639 | TMEM231/MKS1/TMEM17/TMEM216 | 4 | FALSE | FALSE |
| robust_up | CC | GO:0042613 | MHC class II protein complex | 4/1304 | 12/11342 | 0.0403843947975845 | 0.952178182434335 | 0.951841842560639 | B2M/HLA-DMB/CD74/HLA-DOA | 4 | FALSE | FALSE |
| robust_up | CC | GO:0031045 | dense core granule | 6/1304 | 23/11342 | 0.0413177583442182 | 0.952178182434335 | 0.951841842560639 | CADPS/ADAM8/KIF1A/SOD1/PENK/PLCB2 | 6 | FALSE | FALSE |
| robust_up | CC | GO:0098803 | respiratory chain complex | 15/1304 | 81/11342 | 0.0413399011126558 | 0.952178182434335 | 0.951841842560639 | COX7A2L/NDUFB8/NDUFV3/COX8A/NDUFB5/MT-ND4L | 15 | FALSE | FALSE |
| robust_up | CC | GO:0097542 | ciliary tip | 8/1304 | 35/11342 | 0.0415379744014978 | 0.952178182434335 | 0.951841842560639 | DYNLL2/DYNLL1/IFT22/DYNC2LI1/IFT43/KIF3C/IFT20/IFT | 8 | FALSE | FALSE |

| set | ONTOLOGY | ID | Description | GeneRatio | BgRatio | pvalue | p.adjust | qvalue | geneID | Count | contains_NPPA | contains_NPPB |
|---|---|---|---|---|---|---|---|---|---|---|---|---|
| robust_up | CC | GO:0005643 | nuclear pore | 15/1304 | 82/11342 | 0.0454356049203803 | 0.99177292506259 | 0.991422599055856 | NUP43/NUP37/RANBP17/XPO4/SUMO1/MAD2L1/SNUP | 15 | FALSE | FALSE |
| robust_up | CC | GO:0042611 | MHC protein complex | 5/1304 | 18/11342 | 0.0476039111713552 | 0.99177292506259 | 0.991422599055856 | B2M/HLA-DMB/HLA-B/CD74/HLA-DOA | 5 | FALSE | FALSE |
| robust_up | CC | GO:0005604 | basement membrane | 15/1304 | 83/11342 | 0.0498091520140477 | 0.99177292506259 | 0.991422599055856 | COLQ/COL4A5/SPN/COL16A1/APLP1/COL24A1/SMOC2/ | 15 | FALSE | FALSE |
| robust_up | CC | GO:0034707 | chloride channel complex | 6/1304 | 24/11342 | 0.0499214559595263 | 0.99177292506259 | 0.991422599055856 | CLCN2/GABRE/MFSD8/SLC26A6/CLCNKB/TTYH2 | 6 | FALSE | FALSE |
| robust_up | CC | GO:0044615 | nuclear pore nuclear basket | 4/1304 | 13/11342 | 0.0531729691551687 | 0.999999588263341 | 0.999646356335308 | MAD2L1/ZC3HC1/CETN2/CETN3 | 4 | FALSE | FALSE |
| robust_up | CC | GO:0005759 | mitochondrial matrix | 64/1304 | 459/11342 | 0.0572964512018232 | 0.999999588263341 | 0.999646356335308 | PYCR2/MRPS21/NDUFB8/PARS2/FECH/ALDH4A1/ALDH1 | 64 | FALSE | FALSE |
| robust_up | CC | GO:1904115 | axon cytoplasm | 10/1304 | 51/11342 | 0.0622323888214243 | 0.999999588263341 | 0.999646356335308 | HSPB1/DYNLL1/AP3M2/BLOC1S5/DLG2/UCHL1/KIF1A/S | 10 | FALSE | FALSE |
| robust_up | CC | GO:0005874 | microtubule | 48/1304 | 335/11342 | 0.0623186462494706 | 0.999999588263341 | 0.999646356335308 | KIF13A/TBCA/BEX4/LRRC49/DYNLL2/SKA2/KATNAL2/M | 48 | FALSE | FALSE |
| robust_up | CC | GO:0097730 | non-motile cilium | 15/1304 | 86/11342 | 0.0646658418392686 | 0.999999588263341 | 0.999646356335308 | DYNLL2/TTC8/NPHP1/CIB2/PCDHB15/CETN2/NAPEPLD/[illegible] | 15 | FALSE | FALSE |
| robust_up | CC | GO:0032391 | photoreceptor connecting cilium | 7/1304 | 32/11342 | 0.0673284497706847 | 0.999999588263341 | 0.999646356335308 | TTC8/NPHP1/PCDHB15/CETN2/TBCC/IFT20/CETN3 | 7 | FALSE | FALSE |
| robust_up | CC | GO:0008305 | integrin complex | 6/1304 | 26/11342 | 0.0701903199638233 | 0.999999588263341 | 0.999646356335308 | ITGA4/TSPAN32/ITGAX/ITGB6/ITGAE/ITGA2 | 6 | FALSE | FALSE |
| robust_up | CC | GO:0005881 | cytoplasmic microtubule | 12/1304 | 66/11342 | 0.0712945349826937 | 0.999999588263341 | 0.999646356335308 | SNPH/BICD1/DYNC2LI1/REEP4/MAPRE3/MID1/SPACA9/ | 12 | FALSE | FALSE |
| robust_up | CC | GO:0016591 | RNA polymerase II, holoenzyme | 12/1304 | 66/11342 | 0.0712945349826937 | 0.999999588263341 | 0.999646356335308 | TUFT1/MNAT1/GTF2E1/POLR2L/GTF2H3/GTF2F2/MYZA | 12 | FALSE | FALSE |
| robust_up | CC | GO:0031968 | organelle outer membrane | 32/1304 | 217/11342 | 0.0829229319786465 | 0.999999588263341 | 0.999646356335308 | NLRX1/BAX/VDAC3/CYB5B/ARMCX6/ACSL6/USP30/APO | 32 | FALSE | FALSE |
| robust_up | CC | GO:0098992 | neuronal dense core vesicle | 4/1304 | 15/11342 | 0.0844720431068654 | 0.999999588263341 | 0.999646356335308 | CADPS/KIF1A/PENK/PLCB2 | 4 | FALSE | FALSE |
| robust_up | CC | GO:0032994 | protein-lipid complex | 5/1304 | 21/11342 | 0.084926466807129 | 0.999999588263341 | 0.999646356335308 | APOA1/APOO/PEX3/CLU/BIN1 | 5 | FALSE | FALSE |
| robust_up | CC | GO:1990204 | oxidoreductase complex | 15/1304 | 90/11342 | 0.0887215595350248 | 0.999999588263341 | 0.999646356335308 | NDUFB8/NDUFV3/CYB5B/NDUFB5/DLD/MT-ND4L/NDUF | 15 | FALSE | FALSE |
| robust_up | CC | GO:0019867 | outer membrane | 32/1304 | 219/11342 | 0.0911375870863604 | 0.999999588263341 | 0.999646356335308 | NLRX1/BAX/VDAC3/CYB5B/ARMCX6/ACSL6/USP30/APO | 32 | FALSE | FALSE |
| robust_up | CC | GO:0097733 | photoreceptor cell cilium | 11/1304 | 62/11342 | 0.0940568454492909 | 0.999999588263341 | 0.999646356335308 | TTC8/NPHP1/CIB2/PCDHB15/CETN2/NAPEPLD/LYAR/TB[illegible] | 11 | FALSE | FALSE |
| robust_up | CC | GO:0000439 | transcription factor TFIIH core complex | 3/1304 | 10/11342 | 0.0981776930019507 | 0.999999588263341 | 0.999646356335308 | MNAT1/GTF2H3/GTF2H5 | 3 | FALSE | FALSE |
| robust_up | CC | GO:0000940 | outer kinetochore | 3/1304 | 10/11342 | 0.0981776930019507 | 0.999999588263341 | 0.999646356335308 | SKA2/BOD1/CCNB1 | 3 | FALSE | FALSE |
| robust_up | CC | GO:0034364 | high-density lipoprotein particle | 3/1304 | 10/11342 | 0.0981776930019507 | 0.999999588263341 | 0.999646356335308 | APOA1/APOO/CLU | 3 | FALSE | FALSE |
| robust_up | CC | GO:1990062 | RPAP3/R2TP/prefoldin-like complex | 3/1304 | 10/11342 | 0.0981776930019507 | 0.999999588263341 | 0.999646356335308 | PFDN2/RUVBL1/PDRG1 | 3 | FALSE | FALSE |
| robust_up | CC | GO:0005875 | microtubule associated complex | 16/1304 | 101/11342 | 0.114278877044469 | 0.999999588263341 | 0.999646356335308 | KIF13A/DYNLL2/KATNAL2/DYNLL1/DCTN6/FNTB/DYNC2 | 16 | FALSE | FALSE |
| robust_up | CC | GO:0005742 | mitochondrial outer membrane translocase complex | 4/1304 | 17/11342 | 0.122810688064174 | 0.999999588263341 | 0.999646356335308 | APOO/MTX2/CHCHD6/TOMM7 | 4 | FALSE | FALSE |
| robust_up | CC | GO:0005778 | peroxisomal membrane | 10/1304 | 58/11342 | 0.12370445574866 | 0.999999588263341 | 0.999646356335308 | PEX19/PEX1/ACSL6/USP30/PEX3/PEX12/GDAP1/DECR2 | 10 | FALSE | FALSE |
| robust_up | CC | GO:0031903 | microbody membrane | 10/1304 | 58/11342 | 0.12370445574866 | 0.999999588263341 | 0.999646356335308 | PEX19/PEX1/ACSL6/USP30/PEX3/PEX12/GDAP1/DECR2 | 10 | FALSE | FALSE |
| robust_up | CC | GO:0000109 | nucleotide-excision repair complex | 3/1304 | 11/11342 | 0.123913150065511 | 0.999999588263341 | 0.999646356335308 | CETN2/XPC/SLX4 | 3 | FALSE | FALSE |
| robust_up | CC | GO:0001401 | SAM complex | 3/1304 | 11/11342 | 0.123913150065511 | 0.999999588263341 | 0.999646356335308 | APOO/MTX2/CHCHD6 | 3 | FALSE | FALSE |
| robust_up | CC | GO:0005662 | DNA replication factor A complex | 3/1304 | 11/11342 | 0.123913150065511 | 0.999999588263341 | 0.999646356335308 | HELB/RPA1/RPA3 | 3 | FALSE | FALSE |
| robust_up | CC | GO:0005675 | transcription factor TFIIH holo complex | 3/1304 | 11/11342 | 0.123913150065511 | 0.999999588263341 | 0.999646356335308 | MNAT1/GTF2H3/GTF2H5 | 3 | FALSE | FALSE |
| robust_up | CC | GO:0140275 | MIB complex | 3/1304 | 11/11342 | 0.123913150065511 | 0.999999588263341 | 0.999646356335308 | APOO/MTX2/CHCHD6 | 3 | FALSE | FALSE |
| robust_up | CC | GO:0098636 | protein complex involved in cell adhesion | 8/1304 | 44/11342 | 0.126166318619886 | 0.999999588263341 | 0.999646356335308 | JAM3/ITGA4/TSPAN32/ITGAX/ITGB6/ITGAE/ITGA2/LGAL | 8 | FALSE | FALSE |
| robust_up | CC | GO:0005871 | kinesin complex | 6/1304 | 31/11342 | 0.138351869380371 | 0.999999588263341 | 0.999646356335308 | KIF13A/KIF22/KIF1A/KLC1/KIF3C/KIF9 | 6 | FALSE | FALSE |
| robust_up | CC | GO:0030315 | T-tubule | 7/1304 | 38/11342 | 0.139594357053209 | 0.999999588263341 | 0.999646356335308 | SCN2B/NOS1/SLC30A1/KCNJ3/FXYD1/BIN1/CACNB3 | 7 | FALSE | FALSE |
| robust_up | CC | GO:0035861 | site of double-strand break | 13/1304 | 82/11342 | 0.143428695358712 | 0.999999588263341 | 0.999646356335308 | HELB/DYNLL1/PARP3/PNKP/RPA1/IFFO1/SIRT7/RHNO1/ | 13 | FALSE | FALSE |
| robust_up | CC | GO:0045277 | respiratory chain complex IV | 4/1304 | 18/11342 | 0.14429833860498 | 0.999999588263341 | 0.999646356335308 | COX7A2L/COX8A/COX5B/MT-CO3 | 4 | FALSE | FALSE |
| robust_up | CC | GO:0098799 | outer mitochondrial membrane protein complex | 4/1304 | 18/11342 | 0.14429833860498 | 0.999999588263341 | 0.999646356335308 | APOO/MTX2/CHCHD6/TOMM7 | 4 | FALSE | FALSE |
| robust_up | CC | GO:0009897 | external side of plasma membrane | 26/1304 | 183/11342 | 0.148920049613692 | 0.999999588263341 | 0.999646356335308 | SELL/THY1/TNFRSF4/SPN/CXCL9/PTPRC/ITGAX/IL11RA | 26 | FALSE | FALSE |
| robust_up | CC | GO:0005657 | replication fork | 10/1304 | 61/11342 | 0.157563068077222 | 0.999999588263341 | 0.999646356335308 | HELB/RFC4/RECQL5/RPA1/HLTF/WDHD1/PRIMPOL/RP | 10 | FALSE | FALSE |
| robust_up | CC | GO:0005686 | U2 snRNP | 5/1304 | 26/11342 | 0.171854933539117 | 0.999999588263341 | 0.999646356335308 | SNRPB2/SF3B6/SNRPN/SF3A2/RBMX2 | 5 | FALSE | FALSE |
| robust_up | CC | GO:0070847 | core mediator complex | 5/1304 | 26/11342 | 0.171854933539117 | 0.999999588263341 | 0.999646356335308 | MED11/MED18/MED22/MED31/MED30 | 5 | FALSE | FALSE |
| robust_up | CC | GO:0000786 | nucleosome | 6/1304 | 33/11342 | 0.171937750503981 | 0.999999588263341 | 0.999646356335308 | MEAF6/RUVBL1/ACTR6/MBTD1/DMAP1/ZNHIT1 | 6 | FALSE | FALSE |
| robust_up | CC | GO:0008250 | oligosaccharyltransferase complex | 3/1304 | 13/11342 | 0.181330998288049 | 0.999999588263341 | 0.999646356335308 | OST4/TUSC3/TMEM258 | 3 | FALSE | FALSE |
| robust_up | CC | GO:0097550 | transcription preinitiation complex | 3/1304 | 13/11342 | 0.181330998288049 | 0.999999588263341 | 0.999646356335308 | RECQL5/GTF2H3/BRF2 | 3 | FALSE | FALSE |
| robust_up | CC | GO:0090734 | site of DNA damage | 16/1304 | 109/11342 | 0.182904209975086 | 0.999999588263341 | 0.999646356335308 | HELB/DYNLL1/PARP3/PNKP/RPA1/IFFO1/SIRT7/PARP9/ | 16 | FALSE | FALSE |
| robust_up | CC | GO:0031463 | Cul3-RING ubiquitin ligase complex | 9/1304 | 56/11342 | 0.189075836845101 | 0.999999588263341 | 0.999646356335308 | KLHL12/KLHL13/KLHL6/PDCD6/KCTD17/IVNS1ABP/KCTD | 9 | FALSE | FALSE |
| robust_up | CC | GO:0032420 | stereocilium | 6/1304 | 34/11342 | 0.189878190792171 | 0.999999588263341 | 0.999646356335308 | BBS2/HOMER2/CIB2/MORN4/IFT20/ELMOD3 | 6 | FALSE | FALSE |
| robust_up | CC | GO:0032590 | dendrite membrane | 4/1304 | 20/11342 | 0.191116185231184 | 0.999999588263341 | 0.999646356335308 | THY1/SLC9A5/CLCN2/GABRE | 4 | FALSE | FALSE |
| robust_up | CC | GO:1902495 | transmembrane transporter complex | 34/1304 | 254/11342 | 0.194374491376252 | 0.999999588263341 | 0.999646356335308 | SCN2B/COX7A2L/NDUFB8/NDUFV3/SUMO1/PTPA/COX8 | 34 | FALSE | FALSE |
| robust_up | CC | GO:0017053 | transcription repressor complex | 10/1304 | 65/11342 | 0.208942556715069 | 0.999999588263341 | 0.999646356335308 | CCND1/C1D/HDAC3/AKIRIN2/CRY2/MEN1/MDM4/LIN9/ | 10 | FALSE | FALSE |
| robust_up | CC | GO:0030992 | intraciliary transport particle B | 3/1304 | 14/11342 | 0.21226934756411 | 0.999999588263341 | 0.999646356335308 | IFT22/IFT20/IFT80 | 3 | FALSE | FALSE |
| robust_up | CC | GO:0097440 | apical dendrite | 3/1304 | 14/11342 | 0.21226934756411 | 0.999999588263341 | 0.999646356335308 | CLU/OSBP2/CPEB3 | 3 | FALSE | FALSE |
| robust_up | CC | GO:0000242 | pericentriolar material | 4/1304 | 21/11342 | 0.216102001330962 | 0.999999588263341 | 0.999646356335308 | NEK1/TUBE1/CEP192/TUBG2 | 4 | FALSE | FALSE |
| robust_up | CC | GO:0030990 | intraciliary transport particle | 4/1304 | 21/11342 | 0.216102001330962 | 0.999999588263341 | 0.999646356335308 | IFT22/IFT43/IFT20/IFT80 | 4 | FALSE | FALSE |
| robust_up | CC | GO:0046930 | pore complex | 4/1304 | 21/11342 | 0.216102001330962 | 0.999999588263341 | 0.999646356335308 | BAX/VDAC3/PLEKHA7/BAK1 | 4 | FALSE | FALSE |
| robust_up | CC | GO:0000428 | DNA-directed RNA polymerase complex | 13/1304 | 89/11342 | 0.219137071678819 | 0.999999588263341 | 0.999646356335308 | TUFT1/MNAT1/GTF2E1/POLR2L/GTF2H3/GTF2F2/PRIM[illegible] | 13 | FALSE | FALSE |
| robust_up | CC | GO:0044304 | main axon | 7/1304 | 43/11342 | 0.219521895474639 | 0.999999588263341 | 0.999646356335308 | SCN2B/THY1/DLG2/CLCN2/KCNA4/NAV1/BIN1 | 7 | FALSE | FALSE |
| robust_up | CC | GO:0001669 | acrosomal vesicle | 10/1304 | 66/11342 | 0.222769241717708 | 0.999999588263341 | 0.999646356335308 | TUBA8/ICA1L/DLD/SPACA9/IFT20/KIT/RAB2B/OSBP2/PP | 10 | FALSE | FALSE |
| robust_up | CC | GO:0031514 | motile cilium | 16/1304 | 113/11342 | 0.223481613909142 | 0.999999588263341 | 0.999646356335308 | TTLL1/BBS2/ZMYND12/DYNC2LI1/NPHP1/CCDC40/CETN | 16 | FALSE | FALSE |
| robust_up | CC | GO:0032421 | stereocilium bundle | 6/1304 | 36/11342 | 0.227726254320377 | 0.999999588263341 | 0.999646356335308 | BBS2/HOMER2/CIB2/MORN4/IFT20/ELMOD3 | 6 | FALSE | FALSE |
| robust_up | CC | GO:0030880 | RNA polymerase complex | 13/1304 | 90/11342 | 0.231148566663023 | 0.999999588263341 | 0.999646356335308 | TUFT1/MNAT1/GTF2E1/POLR2L/GTF2H3/GTF2F2/PRIM[illegible] | 13 | FALSE | FALSE |

| set | ONTOLOGY | ID | Description | GeneRatio | BgRatio | pvalue | p.adjust | qvalue | geneID | Count | contains_NPPA | contains_NPPB |
|---|---|---|---|---|---|---|---|---|---|---|---|---|
| robust_up | CC | GO:0031012 | extracellular matrix | 39/1304 | 302/11342 | 0.24116206330933 | 0.999999588263341 | 0.999646356335308 | ANXA7/HSD17B12/COLQ/COL4A5/SPN/COL16A1/APLP1 | 39 | FALSE | FALSE |
| robust_up | CC | GO:0098554 | cytoplasmic side of endoplasmic reticulum membrane | 4/1304 | 22/11342 | 0.241904787332656 | 0.999999588263341 | 0.999646356335308 | ALG14/GNRH1/RPS26/DNAJB2 | 4 | FALSE | FALSE |
| robust_up | CC | GO:0000315 | organellar large ribosomal subunit | 8/1304 | 52/11342 | 0.24370008589469 | 0.999999588263341 | 0.999646356335308 | MRPL46/MRPL10/MRPL45/MRPL30/MRPL2/MRPL52/M[illegible] | 8 | FALSE | FALSE |
| robust_up | CC | GO:0005762 | mitochondrial large ribosomal subunit | 8/1304 | 52/11342 | 0.24370008589469 | 0.999999588263341 | 0.999646356335308 | MRPL46/MRPL10/MRPL45/MRPL30/MRPL2/MRPL52/M[illegible] | 8 | FALSE | FALSE |
| robust_up | CC | GO:0031011 | Ino80 complex | 3/1304 | 15/11342 | 0.244218673678422 | 0.999999588263341 | 0.999646356335308 | RUVBL1/TFPT/INO80C | 3 | FALSE | FALSE |
| robust_up | CC | GO:0030312 | external encapsulating structure | 39/1304 | 303/11342 | 0.247907368306106 | 0.999999588263341 | 0.999646356335308 | ANXA7/HSD17B12/COLQ/COL4A5/SPN/COL16A1/APLP1 | 39 | FALSE | FALSE |
| robust_up | CC | GO:1990351 | transporter complex | 35/1304 | 271/11342 | 0.25524044598216 | 0.999999588263341 | 0.999646356335308 | SCN2B/COX7A2L/NDUFB8/NDUFV3/SUMO1/PTPA/COX8 | 35 | FALSE | FALSE |
| robust_up | CC | GO:0097546 | ciliary base | 5/1304 | 30/11342 | 0.258048792453479 | 0.999999588263341 | 0.999646356335308 | PRKACB/PRKAR2B/SPACA9/IFT20/NPHP3 | 5 | FALSE | FALSE |
| robust_up | CC | GO:0000502 | proteasome complex | 9/1304 | 61/11342 | 0.263950608538417 | 0.999999588263341 | 0.999646356335308 | HSPB1/PSMB4/PAAF1/PSMB10/PSMD10/PSMD9/SEM1/ | 9 | FALSE | FALSE |
| robust_up | CC | GO:0000118 | histone deacetylase complex | 11/1304 | 77/11342 | 0.267626419681793 | 0.999999588263341 | 0.999646356335308 | HDAC9/ANP32E/RUVBL1/HDAC3/MTA3/HDAC11/ACTR6 | 11 | FALSE | FALSE |
| robust_up | CC | GO:0016459 | myosin complex | 6/1304 | 38/11342 | 0.267723797114894 | 0.999999588263341 | 0.999646356335308 | MYO1F/DYNLL2/MYL2/CCDC102A/CGNL1/LIMCH1 | 6 | FALSE | FALSE |
| robust_up | CC | GO:0016592 | mediator complex | 6/1304 | 38/11342 | 0.267723797114894 | 0.999999588263341 | 0.999646356335308 | MED11/MED18/BCLAF3/MED22/MED31/MED30 | 6 | FALSE | FALSE |
| robust_up | CC | GO:0042383 | sarcolemma | 15/1304 | 109/11342 | 0.268170708699831 | 0.999999588263341 | 0.999646356335308 | SCN2B/NOS1/SNTB1/CIB2/PGM5/SLC30A1/SSPN/SGCG/ | 15 | FALSE | FALSE |
| robust_up | CC | GO:0035267 | NuA4 histone acetyltransferase complex | 4/1304 | 23/11342 | 0.268350603522974 | 0.999999588263341 | 0.999646356335308 | MEAF6/RUVBL1/MBTD1/DMAP1 | 4 | FALSE | FALSE |
| robust_up | CC | GO:0043189 | H4/H2A histone acetyltransferase complex | 4/1304 | 23/11342 | 0.268350603522974 | 0.999999588263341 | 0.999646356335308 | MEAF6/RUVBL1/MBTD1/DMAP1 | 4 | FALSE | FALSE |
| robust_up | CC | GO:0005868 | cytoplasmic dynein complex | 3/1304 | 16/11342 | 0.276849074520054 | 0.999999588263341 | 0.999646356335308 | DYNLL2/DYNLL1/DYNC2LI1 | 3 | FALSE | FALSE |
| robust_up | CC | GO:0012510 | trans-Golgi network transport vesicle membrane | 3/1304 | 16/11342 | 0.276849074520054 | 0.999999588263341 | 0.999646356335308 | CLTCL1/RASSF9/AP4B1 | 3 | FALSE | FALSE |
| robust_up | CC | GO:0055029 | nuclear DNA-directed RNA polymerase complex | 12/1304 | 86/11342 | 0.281945528955067 | 0.999999588263341 | 0.999646356335308 | TUFT1/MNAT1/GTF2E1/POLR2L/GTF2H3/GTF2F2/MYZA | 12 | FALSE | FALSE |
| robust_up | CC | GO:0032993 | protein-DNA complex | 16/1304 | 119/11342 | 0.290663958829663 | 0.999999588263341 | 0.999646356335308 | HELB/MEAF6/RAD52/RECQL5/RPA1/RUVBL1/ORC3/GTF | 16 | FALSE | FALSE |
| robust_up | CC | GO:0005923 | bicellular tight junction | 12/1304 | 87/11342 | 0.295705332838646 | 0.999999588263341 | 0.999646356335308 | JAM3/JAML/CCND1/LIN7B/TJAP1/NPHP1/PLXDC1/CYTH | 12 | FALSE | FALSE |
| robust_up | CC | GO:0070069 | cytochrome complex | 5/1304 | 32/11342 | 0.304461050434833 | 0.999999588263341 | 0.999646356335308 | COX7A2L/COX8A/COX5B/UQCRQ/MT-CO3 | 5 | FALSE | FALSE |
| robust_up | CC | GO:0005839 | proteasome core complex | 3/1304 | 17/11342 | 0.309857300189172 | 0.999999588263341 | 0.999646356335308 | PSMB4/PSMB10/PSMA2 | 3 | FALSE | FALSE |
| robust_up | CC | GO:0071004 | U2-type prespliceosome | 3/1304 | 17/11342 | 0.309857300189172 | 0.999999588263341 | 0.999646356335308 | LSM7/SNRPN/SF3A2 | 3 | FALSE | FALSE |
| robust_up | CC | GO:0071010 | prespliceosome | 3/1304 | 17/11342 | 0.309857300189172 | 0.999999588263341 | 0.999646356335308 | LSM7/SNRPN/SF3A2 | 3 | FALSE | FALSE |
| robust_up | CC | GO:0098800 | inner mitochondrial membrane protein complex | 7/1304 | 48/11342 | 0.311696937230093 | 0.999999588263341 | 0.999646356335308 | PAM16/APOO/TIMM29/MTX2/CHCHD10/CHCHD6/GRPE | 7 | FALSE | FALSE |
| robust_up | CC | GO:0000776 | kinetochore | 17/1304 | 129/11342 | 0.311938042117238 | 0.999999588263341 | 0.999646356335308 | ORC2/SKA2/NUP43/NUP37/MEAF6/DYNLL1/DCTN6/MA | 17 | FALSE | FALSE |
| robust_up | CC | GO:0072686 | mitotic spindle | 19/1304 | 146/11342 | 0.317913067614582 | 0.999999588263341 | 0.999646356335308 | DYNLL1/EPB41/EML4/ATAT1/LIMK2/TMEM9/MAD2L1/I[illegible] | 19 | FALSE | FALSE |
| robust_up | CC | GO:0000346 | transcription export complex | 2/1304 | 10/11342 | 0.322167093496779 | 0.999999588263341 | 0.999646356335308 | DDX39B/CHTOP | 2 | FALSE | FALSE |
| robust_up | CC | GO:0002177 | manchette | 2/1304 | 10/11342 | 0.322167093496779 | 0.999999588263341 | 0.999646356335308 | STK33/IFT20 | 2 | FALSE | FALSE |
| robust_up | CC | GO:0005687 | U4 snRNP | 2/1304 | 10/11342 | 0.322167093496779 | 0.999999588263341 | 0.999646356335308 | DDX39B/SNRPN | 2 | FALSE | FALSE |
| robust_up | CC | GO:0005736 | RNA polymerase I complex | 2/1304 | 10/11342 | 0.322167093496779 | 0.999999588263341 | 0.999646356335308 | POLR2L/POLR2F | 2 | FALSE | FALSE |
| robust_up | CC | GO:0005921 | gap junction | 2/1304 | 10/11342 | 0.322167093496779 | 0.999999588263341 | 0.999646356335308 | GJA3/SPECC1L | 2 | FALSE | FALSE |
| robust_up | CC | GO:0017119 | Golgi transport complex | 2/1304 | 10/11342 | 0.322167093496779 | 0.999999588263341 | 0.999646356335308 | COG6/COG7 | 2 | FALSE | FALSE |
| robust_up | CC | GO:0019774 | proteasome core complex, beta-subunit complex | 2/1304 | 10/11342 | 0.322167093496779 | 0.999999588263341 | 0.999646356335308 | PSMB4/PSMB10 | 2 | FALSE | FALSE |
| robust_up | CC | GO:0031080 | nuclear pore outer ring | 2/1304 | 10/11342 | 0.322167093496779 | 0.999999588263341 | 0.999646356335308 | NUP43/NUP37 | 2 | FALSE | FALSE |
| robust_up | CC | GO:0031588 | nucleotide-activated protein kinase complex | 2/1304 | 10/11342 | 0.322167093496779 | 0.999999588263341 | 0.999646356335308 | SESN2/PRKAB2 | 2 | FALSE | FALSE |
| robust_up | CC | GO:0032591 | dendritic spine membrane | 2/1304 | 10/11342 | 0.322167093496779 | 0.999999588263341 | 0.999646356335308 | SLC9A5/CLCN2 | 2 | FALSE | FALSE |
| robust_up | CC | GO:0033268 | node of Ranvier | 2/1304 | 10/11342 | 0.322167093496779 | 0.999999588263341 | 0.999646356335308 | SCN2B/BIN1 | 2 | FALSE | FALSE |
| robust_up | CC | GO:0071014 | post-mRNA release spliceosomal complex | 2/1304 | 10/11342 | 0.322167093496779 | 0.999999588263341 | 0.999646356335308 | CCDC12/SYF2 | 2 | FALSE | FALSE |
| robust_up | CC | GO:0097449 | astrocyte projection | 2/1304 | 10/11342 | 0.322167093496779 | 0.999999588263341 | 0.999646356335308 | GFAP/CLCN2 | 2 | FALSE | FALSE |
| robust_up | CC | GO:1905369 | endopeptidase complex | 12/1304 | 89/11342 | 0.32375421800796 | 0.999999588263341 | 0.999646356335308 | HSPB1/PSMB4/CRADD/SPCS1/PAAF1/PSMB10/PSMD10 | 12 | FALSE | FALSE |
| robust_up | CC | GO:0099513 | polymeric cytoskeletal fiber | 56/1304 | 457/11342 | 0.323859407132581 | 0.999999588263341 | 0.999646356335308 | JAM3/KIF13A/PDLIM2/TBCA/BEX4/LRRC49/DYNLL2/SKA | 56 | FALSE | FALSE |
| robust_up | CC | GO:0000228 | nuclear chromosome | 22/1304 | 172/11342 | 0.32993169728232 | 0.999999588263341 | 0.999646356335308 | ORC2/ANP32E/SWI5/ORC6/HELB/RPA1/SIRT7/RUVBL1/ | 22 | FALSE | FALSE |
| robust_up | CC | GO:0005637 | nuclear inner membrane | 6/1304 | 41/11342 | 0.330462862146473 | 0.999999588263341 | 0.999646356335308 | P2RX6/FAM169A/IFFO1/DPY19L2/ARL6IP6/UNC50 | 6 | FALSE | FALSE |
| robust_up | CC | GO:0000779 | condensed chromosome, centromeric region | 18/1304 | 139/11342 | 0.332088598007743 | 0.999999588263341 | 0.999646356335308 | ORC2/SKA2/NUP43/NUP37/MEAF6/DYNLL1/DCTN6/MA | 18 | FALSE | FALSE |
| robust_up | CC | GO:0005865 | striated muscle thin filament | 3/1304 | 18/11342 | 0.34296909250601 | 0.999999588263341 | 0.999646356335308 | TNNI3/TNNI1/TNNT3 | 3 | FALSE | FALSE |
| robust_up | CC | GO:0032039 | integrator complex | 3/1304 | 18/11342 | 0.34296909250601 | 0.999999588263341 | 0.999646356335308 | INTS3/SEM1/INTS9 | 3 | FALSE | FALSE |
| robust_up | CC | GO:0034358 | plasma lipoprotein particle | 3/1304 | 18/11342 | 0.34296909250601 | 0.999999588263341 | 0.999646356335308 | APOA1/APOO/CLU | 3 | FALSE | FALSE |
| robust_up | CC | GO:1990777 | lipoprotein particle | 3/1304 | 18/11342 | 0.34296909250601 | 0.999999588263341 | 0.999646356335308 | APOA1/APOO/CLU | 3 | FALSE | FALSE |
| robust_up | CC | GO:0098798 | mitochondrial protein-containing complex | 21/1304 | 165/11342 | 0.343767629430111 | 0.999999588263341 | 0.999646356335308 | BAX/MRPS21/MRPL46/MRPL10/PAM16/APOO/MRPS14/ | 21 | FALSE | FALSE |
| robust_up | CC | GO:0030286 | dynein complex | 4/1304 | 26/11342 | 0.349892422032773 | 0.999999588263341 | 0.999646356335308 | DYNLL2/DYNLL1/DYNC2LI1/DNAL4 | 4 | FALSE | FALSE |
| robust_up | CC | GO:0030867 | rough endoplasmic reticulum membrane | 4/1304 | 26/11342 | 0.349892422032773 | 0.999999588263341 | 0.999646356335308 | SEC61A2/RP9/GNRH1/RPS26 | 4 | FALSE | FALSE |
| robust_up | CC | GO:0000931 | gamma-tubulin ring complex | 2/1304 | 11/11342 | 0.366223525370394 | 0.999999588263341 | 0.999646356335308 | MZT1/TUBG2 | 2 | FALSE | FALSE |
| robust_up | CC | GO:0000939 | inner kinetochore | 2/1304 | 11/11342 | 0.366223525370394 | 0.999999588263341 | 0.999646356335308 | ORC2/CENPP | 2 | FALSE | FALSE |
| robust_up | CC | GO:0001527 | microfibril | 2/1304 | 11/11342 | 0.366223525370394 | 0.999999588263341 | 0.999646356335308 | THSD4/EFEMP2 | 2 | FALSE | FALSE |
| robust_up | CC | GO:0032809 | neuronal cell body membrane | 2/1304 | 11/11342 | 0.366223525370394 | 0.999999588263341 | 0.999646356335308 | THY1/ATP1A3 | 2 | FALSE | FALSE |
| robust_up | CC | GO:0034361 | very-low-density lipoprotein particle | 2/1304 | 11/11342 | 0.366223525370394 | 0.999999588263341 | 0.999646356335308 | APOA1/APOO | 2 | FALSE | FALSE |
| robust_up | CC | GO:0034385 | triglyceride-rich plasma lipoprotein particle | 2/1304 | 11/11342 | 0.366223525370394 | 0.999999588263341 | 0.999646356335308 | APOA1/APOO | 2 | FALSE | FALSE |
| robust_up | CC | GO:0043083 | synaptic cleft | 2/1304 | 11/11342 | 0.366223525370394 | 0.999999588263341 | 0.999646356335308 | COLQ/C22orf39 | 2 | FALSE | FALSE |
| robust_up | CC | GO:0120111 | neuron projection cytoplasm | 10/1304 | 76/11342 | 0.375575854968514 | 0.999999588263341 | 0.999646356335308 | HSPB1/DYNLL1/AP3M2/BLOC1S5/DLG2/UCHL1/KIF1A/S | 10 | FALSE | FALSE |
| robust_up | CC | GO:0031672 | A band | 5/1304 | 35/11342 | 0.37587245777121 | 0.999999588263341 | 0.999646356335308 | MYL2/KCTD6/S100A1/MYOM2/PPP1R12B | 5 | FALSE | FALSE |
| robust_up | CC | GO:0031082 | BLOC complex | 3/1304 | 19/11342 | 0.375940165553575 | 0.999999588263341 | 0.999646356335308 | BLOC1S5/BLOC1S4/HPS4 | 3 | FALSE | FALSE |

| set | ONTOLOGY | ID | Description | GeneRatio | BgRatio | pvalue | p.adjust | qvalue | geneID | Count | contains_NPPA | contains_NPPB |
|---|---|---|---|---|---|---|---|---|---|---|---|---|
| robust_up | CC | GO:0032806 | carboxy-terminal domain protein kinase complex | 3/1304 | 19/11342 | 0.375940165553575 | 0.999999588263341 | 0.999646356335308 | MNAT1/GTF2H3/GTF2H5 | 3 | FALSE | FALSE |
| robust_up | CC | GO:0044306 | neuron projection terminus | 9/1304 | 68/11342 | 0.380162290017874 | 0.999999588263341 | 0.999646356335308 | MME/NOS1/UCHL1/PENK/GNRH1/BSN/SNCA/BIN1/ITGA | 9 | FALSE | FALSE |
| robust_up | CC | GO:0070160 | tight junction | 12/1304 | 93/11342 | 0.38137768864365 | 0.999999588263341 | 0.999646356335308 | JAM3/JAML/CCND1/LIN7B/TJAP1/NPHP1/PLXDC1/CYTH | 12 | FALSE | FALSE |
| robust_up | CC | GO:0005635 | nuclear envelope | 51/1304 | 425/11342 | 0.393222535639465 | 0.999999588263341 | 0.999646356335308 | BAX/SORL1/CCND1/NUP43/NUP37/RANBP17/HPN/XPO[illegible] | 51 | FALSE | FALSE |
| robust_up | CC | GO:0036064 | ciliary basal body | 31/1304 | 255/11342 | 0.398323823706767 | 0.999999588263341 | 0.999646356335308 | TTLL1/BBS2/TTC8/MME/PSMB4/CEP41/DYNC2LI1/TCEA | 31 | FALSE | FALSE |
| robust_up | CC | GO:0043596 | nuclear replication fork | 5/1304 | 36/11342 | 0.399767006714893 | 0.999999588263341 | 0.999646356335308 | HELB/RPA1/HLTF/WDHD1/RPA3 | 5 | FALSE | FALSE |
| robust_up | CC | GO:0043601 | nuclear replisome | 3/1304 | 20/11342 | 0.408556162081055 | 0.999999588263341 | 0.999646356335308 | HELB/RPA1/RPA3 | 3 | FALSE | FALSE |
| robust_up | CC | GO:0097038 | perinuclear endoplasmic reticulum | 3/1304 | 20/11342 | 0.408556162081055 | 0.999999588263341 | 0.999646356335308 | OSBPL7/CLU/OSBP2 | 3 | FALSE | FALSE |
| robust_up | CC | GO:0099738 | cell cortex region | 3/1304 | 20/11342 | 0.408556162081055 | 0.999999588263341 | 0.999646356335308 | PHLDB2/BSN/PPFIA3 | 3 | FALSE | FALSE |
| robust_up | CC | GO:0008540 | proteasome regulatory particle, base subcomplex | 2/1304 | 12/11342 | 0.409117016746843 | 0.999999588263341 | 0.999646356335308 | PSMD10/PSMD9 | 2 | FALSE | FALSE |
| robust_up | CC | GO:0031464 | Cul4A-RING E3 ubiquitin ligase complex | 2/1304 | 12/11342 | 0.409117016746843 | 0.999999588263341 | 0.999646356335308 | CRBN/RBX1 | 2 | FALSE | FALSE |
| robust_up | CC | GO:0032433 | filopodium tip | 2/1304 | 12/11342 | 0.409117016746843 | 0.999999588263341 | 0.999646356335308 | MORN4/CIB1 | 2 | FALSE | FALSE |
| robust_up | CC | GO:0042405 | nuclear inclusion body | 2/1304 | 12/11342 | 0.409117016746843 | 0.999999588263341 | 0.999646356335308 | PABPN1/ATXN1 | 2 | FALSE | FALSE |
| robust_up | CC | GO:0044292 | dendrite terminus | 2/1304 | 12/11342 | 0.409117016746843 | 0.999999588263341 | 0.999646356335308 | GRM1/IFT20 | 2 | FALSE | FALSE |
| robust_up | CC | GO:0098688 | parallel fiber to Purkinje cell synapse | 2/1304 | 12/11342 | 0.409117016746843 | 0.999999588263341 | 0.999646356335308 | P2RX6/KCNJ3 | 2 | FALSE | FALSE |
| robust_up | CC | GO:0070603 | SWI/SNF superfamily-type complex | 11/1304 | 88/11342 | 0.432421429831476 | 0.999999588263341 | 0.999646356335308 | ANP32E/RUVBL1/MTA3/SMARCE1/ACTR6/MTA1/TFPT/[illegible] | 11 | FALSE | FALSE |
| robust_up | CC | GO:0043296 | apical junction complex | 13/1304 | 105/11342 | 0.432614012159936 | 0.999999588263341 | 0.999646356335308 | JAM3/JAML/CCND1/LIN7B/TJAP1/NPHP1/PLXDC1/PLEK | 13 | FALSE | FALSE |
| robust_up | CC | GO:0099568 | cytoplasmic region | 20/1304 | 165/11342 | 0.436288163285222 | 0.999999588263341 | 0.999646356335308 | HSPB1/DYNLL1/AP3M2/BLOC1S5/DYNC2LI1/CCDC40/DL | 20 | FALSE | FALSE |
| robust_up | CC | GO:0060170 | ciliary membrane | 6/1304 | 46/11342 | 0.437575728132268 | 0.999999588263341 | 0.999646356335308 | BBS2/TTC8/TMEM231/NAPEPLD/CYS1/TMEM17 | 6 | FALSE | FALSE |
| robust_up | CC | GO:0016442 | RISC complex | 3/1304 | 21/11342 | 0.440631855539405 | 0.999999588263341 | 0.999646356335308 | AGO4/AGO1/DCP2 | 3 | FALSE | FALSE |
| robust_up | CC | GO:0031312 | extrinsic component of organelle membrane | 3/1304 | 21/11342 | 0.440631855539405 | 0.999999588263341 | 0.999646356335308 | EMC2/BIN1/COQ4 | 3 | FALSE | FALSE |
| robust_up | CC | GO:0036379 | myofilament | 3/1304 | 21/11342 | 0.440631855539405 | 0.999999588263341 | 0.999646356335308 | TNNI3/TNNI1/TNNT3 | 3 | FALSE | FALSE |
| robust_up | CC | GO:0015030 | Cajal body | 7/1304 | 55/11342 | 0.448634854916381 | 0.999999588263341 | 0.999646356335308 | VRK1/TRIM22/HMBOX1/UBL5/SMN1/GAR1/ANGEL2 | 7 | FALSE | FALSE |
| robust_up | CC | GO:0044298 | cell body membrane | 2/1304 | 13/11342 | 0.450532656466624 | 0.999999588263341 | 0.999646356335308 | THY1/ATP1A3 | 2 | FALSE | FALSE |
| robust_up | CC | GO:0045239 | tricarboxylic acid cycle heteromeric enzyme complex | 2/1304 | 13/11342 | 0.450532656466624 | 0.999999588263341 | 0.999646356335308 | DLD/ABHD11 | 2 | FALSE | FALSE |
| robust_up | CC | GO:0098574 | cytoplasmic side of lysosomal membrane | 2/1304 | 13/11342 | 0.450532656466624 | 0.999999588263341 | 0.999646356335308 | GFAP/BORCS7 | 2 | FALSE | FALSE |
| robust_up | CC | GO:0140672 | ATAC complex | 2/1304 | 13/11342 | 0.450532656466624 | 0.999999588263341 | 0.999646356335308 | MBIP/TADA3 | 2 | FALSE | FALSE |
| robust_up | CC | GO:1905368 | peptidase complex | 14/1304 | 115/11342 | 0.452768864657825 | 0.999999588263341 | 0.999646356335308 | HSPB1/PSMB4/CRADD/SPCS1/PAAF1/PSMB10/F3/PSMD | 14 | FALSE | FALSE |
| robust_up | CC | GO:0031594 | neuromuscular junction | 8/1304 | 64/11342 | 0.45775231605222 | 0.999999588263341 | 0.999646356335308 | COLQ/COL4A5/TRIP4/DLG2/CIB2/EPHA7/SYNC/SARM1 | 8 | FALSE | FALSE |
| robust_up | CC | GO:0008180 | COP9 signalosome | 4/1304 | 30/11342 | 0.458346365501259 | 0.999999588263341 | 0.999646356335308 | DYNLL1/COPS7B/COPS4/DOCK7 | 4 | FALSE | FALSE |
| robust_up | CC | GO:0071339 | MLL1 complex | 4/1304 | 30/11342 | 0.458346365501259 | 0.999999588263341 | 0.999646356335308 | PELP1/RUVBL1/MEN1/INO80C | 4 | FALSE | FALSE |
| robust_up | CC | GO:0002102 | podosome | 5/1304 | 39/11342 | 0.470528183815516 | 0.999999588263341 | 0.999646356335308 | ADAM8/BIN2/PHLDB2/FSCN1/KIF9 | 5 | FALSE | FALSE |
| robust_up | CC | GO:0005838 | proteasome regulatory particle | 3/1304 | 22/11342 | 0.472009813677313 | 0.999999588263341 | 0.999646356335308 | PSMD10/PSMD9/SEM1 | 3 | FALSE | FALSE |
| robust_up | CC | GO:0030894 | replisome | 3/1304 | 22/11342 | 0.472009813677313 | 0.999999588263341 | 0.999646356335308 | HELB/RPA1/RPA3 | 3 | FALSE | FALSE |
| robust_up | CC | GO:0031332 | RNAi effector complex | 3/1304 | 22/11342 | 0.472009813677313 | 0.999999588263341 | 0.999646356335308 | AGO4/AGO1/DCP2 | 3 | FALSE | FALSE |
| robust_up | CC | GO:0031904 | endosome lumen | 3/1304 | 22/11342 | 0.472009813677313 | 0.999999588263341 | 0.999646356335308 | B2M/AP4B1/LGMN | 3 | FALSE | FALSE |
| robust_up | CC | GO:0031941 | filamentous actin | 3/1304 | 22/11342 | 0.472009813677313 | 0.999999588263341 | 0.999646356335308 | JAM3/PDLIM2/SPECC1L | 3 | FALSE | FALSE |
| robust_up | CC | GO:0032585 | multivesicular body membrane | 3/1304 | 22/11342 | 0.472009813677313 | 0.999999588263341 | 0.999646356335308 | GIMAP5/SORL1/TMEM9 | 3 | FALSE | FALSE |
| robust_up | CC | GO:0035371 | microtubule plus-end | 3/1304 | 22/11342 | 0.472009813677313 | 0.999999588263341 | 0.999646356335308 | SLAIN1/MAPRE3/TBCB | 3 | FALSE | FALSE |
| robust_up | CC | GO:0000313 | organellar ribosome | 10/1304 | 82/11342 | 0.472258731735639 | 0.999999588263341 | 0.999646356335308 | MRPS21/MRPL46/MRPL10/MRPS14/MRPL45/MRPL30/[illegible] | 10 | FALSE | FALSE |
| robust_up | CC | GO:0005761 | mitochondrial ribosome | 10/1304 | 82/11342 | 0.472258731735639 | 0.999999588263341 | 0.999646356335308 | MRPS21/MRPL46/MRPL10/MRPS14/MRPL45/MRPL30/[illegible] | 10 | FALSE | FALSE |
| robust_up | CC | GO:0045171 | intercellular bridge | 8/1304 | 65/11342 | 0.475774139428699 | 0.999999588263341 | 0.999646356335308 | UNC119/EPB41/PARP3/EML4/TMEM9/IFT43/CYTH4/PY[illegible] | 8 | FALSE | FALSE |
| robust_up | CC | GO:0043204 | perikaryon | 11/1304 | 91/11342 | 0.47824284926425 | 0.999999588263341 | 0.999646356335308 | NCDN/NPPA/SERPINI1/DLG2/CLCN2/ASTN2/PENK/GNRH | 11 | TRUE | FALSE |
| robust_up | CC | GO:0098862 | cluster of actin-based cell projections | 11/1304 | 91/11342 | 0.47824284926425 | 0.999999588263341 | 0.999646356335308 | NPPA/PEX19/BBS2/MME/HOMER2/CIB2/MORN4/ABCG[illegible] | 11 | TRUE | FALSE |
| robust_up | CC | GO:0001917 | photoreceptor inner segment | 4/1304 | 31/11342 | 0.484609911278335 | 0.999999588263341 | 0.999646356335308 | NOS1/CIB2/GUK1/ATP1A3 | 4 | FALSE | FALSE |
| robust_up | CC | GO:0044665 | MLL1/2 complex | 4/1304 | 31/11342 | 0.484609911278335 | 0.999999588263341 | 0.999646356335308 | PELP1/RUVBL1/MEN1/INO80C | 4 | FALSE | FALSE |
| robust_up | CC | GO:0005879 | axonemal microtubule | 2/1304 | 14/11342 | 0.490243207950376 | 0.999999588263341 | 0.999646356335308 | SPACA9/CFAP20 | 2 | FALSE | FALSE |
| robust_up | CC | GO:0005891 | voltage-gated calcium channel complex | 2/1304 | 14/11342 | 0.490243207950376 | 0.999999588263341 | 0.999646356335308 | CACNA2D2/CACNB3 | 2 | FALSE | FALSE |
| robust_up | CC | GO:0016586 | RSC-type complex | 2/1304 | 14/11342 | 0.490243207950376 | 0.999999588263341 | 0.999646356335308 | SMARCE1/BRD7 | 2 | FALSE | FALSE |
| robust_up | CC | GO:0031083 | BLOC-1 complex | 2/1304 | 14/11342 | 0.490243207950376 | 0.999999588263341 | 0.999646356335308 | BLOC1S5/BLOC1S4 | 2 | FALSE | FALSE |
| robust_up | CC | GO:0043186 | P granule | 2/1304 | 14/11342 | 0.490243207950376 | 0.999999588263341 | 0.999646356335308 | ANKRD34C/MAEL | 2 | FALSE | FALSE |
| robust_up | CC | GO:0045495 | pole plasm | 2/1304 | 14/11342 | 0.490243207950376 | 0.999999588263341 | 0.999646356335308 | ANKRD34C/MAEL | 2 | FALSE | FALSE |
| robust_up | CC | GO:0060293 | germ plasm | 2/1304 | 14/11342 | 0.490243207950376 | 0.999999588263341 | 0.999646356335308 | ANKRD34C/MAEL | 2 | FALSE | FALSE |
| robust_up | CC | GO:0035097 | histone methyltransferase complex | 8/1304 | 66/11342 | 0.493649901573254 | 0.999999588263341 | 0.999646356335308 | HDAC9/PELP1/RUVBL1/MEN1/PHF19/BOD1/INO80C/PA | 8 | FALSE | FALSE |
| robust_up | CC | GO:0097525 | spliceosomal snRNP complex | 8/1304 | 66/11342 | 0.493649901573254 | 0.999999588263341 | 0.999646356335308 | SNRPB2/LSM7/SF3B6/DDX39B/SNRPN/LSM4/SF3A2/RB | 8 | FALSE | FALSE |
| robust_up | CC | GO:0032838 | plasma membrane bounded cell projection cytoplasm | 17/1304 | 145/11342 | 0.504671129436643 | 0.999999588263341 | 0.999646356335308 | HSPB1/DYNLL1/AP3M2/BLOC1S5/DYNC2LI1/CCDC40/DL | 17 | FALSE | FALSE |
| robust_up | CC | GO:0097729 | 9+2 motile cilium | 9/1304 | 76/11342 | 0.515742781487295 | 0.999999588263341 | 0.999646356335308 | ZMYND12/CETN2/CBY1/SPACA9/CFAP20/KIF9/SLC26A6 | 9 | FALSE | FALSE |
| robust_up | CC | GO:0000793 | condensed chromosome | 23/1304 | 199/11342 | 0.522802879213411 | 0.999999588263341 | 0.999646356335308 | ORC2/SKA2/NUP43/NUP37/MEAF6/DYNLL1/DCTN6/MA | 23 | FALSE | FALSE |
| robust_up | CC | GO:0099023 | vesicle tethering complex | 7/1304 | 59/11342 | 0.525169439004177 | 0.999999588263341 | 0.999646356335308 | TRAPPC2/VPS52/VIPAS39/COG6/VPS8/EXOC3L1/COG7 | 7 | FALSE | FALSE |
| robust_up | CC | GO:0000795 | synaptonemal complex | 2/1304 | 15/11342 | 0.528093136299907 | 0.999999588263341 | 0.999646356335308 | RPA1/UBE2I | 2 | FALSE | FALSE |
| robust_up | CC | GO:0016581 | NuRD complex | 2/1304 | 15/11342 | 0.528093136299907 | 0.999999588263341 | 0.999646356335308 | MTA3/MTA1 | 2 | FALSE | FALSE |
| robust_up | CC | GO:0090545 | CHD-type complex | 2/1304 | 15/11342 | 0.528093136299907 | 0.999999588263341 | 0.999646356335308 | MTA3/MTA1 | 2 | FALSE | FALSE |

| set | ONTOLOGY | ID | Description | GeneRatio | BgRatio | pvalue | p.adjust | qvalue | geneID | Count | contains_NPPA | contains_NPPB |
|---|---|---|---|---|---|---|---|---|---|---|---|---|
| robust_up | CC | GO:0099086 | synaptonemal structure | 2/1304 | 15/11342 | 0.528093136299907 | 0.999999588263341 | 0.999646356335308 | RPA1/UBE2I | 2 | FALSE | FALSE |
| robust_up | CC | GO:1905286 | serine-type peptidase complex | 2/1304 | 15/11342 | 0.528093136299907 | 0.999999588263341 | 0.999646356335308 | SPCS1/F3 | 2 | FALSE | FALSE |
| robust_up | CC | GO:0033017 | sarcoplasmic reticulum membrane | 4/1304 | 33/11342 | 0.535479192124638 | 0.999999588263341 | 0.999646356335308 | CAMK2B/NOS1/CHERP/ATP2A3 | 4 | FALSE | FALSE |
| robust_up | CC | GO:0034702 | monoatomic ion channel complex | 17/1304 | 148/11342 | 0.540402532772542 | 0.999999588263341 | 0.999646356335308 | SCN2B/SUMO1/PTPA/CACNA2D2/DLG2/CLCN2/KCNA4/[illegible] | 17 | FALSE | FALSE |
| robust_up | CC | GO:0031965 | nuclear membrane | 31/1304 | 272/11342 | 0.549869277201005 | 0.999999588263341 | 0.999646356335308 | CCND1/HPN/SUMO1/P2RX6/ZC3HC1/FAM169A/MRPS14 | 31 | FALSE | FALSE |
| robust_up | CC | GO:0034451 | centriolar satellite | 13/1304 | 114/11342 | 0.556598363758126 | 0.999999588263341 | 0.999646356335308 | NEK1/LRRC49/KLHL12/BBS2/TTC8/KIAA0753/IFT43/CY | 13 | FALSE | FALSE |
| robust_up | CC | GO:0005788 | endoplasmic reticulum lumen | 26/1304 | 229/11342 | 0.558847492198465 | 0.999999588263341 | 0.999646356335308 | APOA1/COL4A5/COL16A1/EOGT/CERCAM/COL24A1/RC[illegible] | 26 | FALSE | FALSE |
| robust_up | CC | GO:0032589 | neuron projection membrane | 4/1304 | 34/11342 | 0.559948185509515 | 0.999999588263341 | 0.999646356335308 | THY1/SLC9A5/CLCN2/GABRE | 4 | FALSE | FALSE |
| robust_up | CC | GO:0019908 | nuclear cyclin-dependent protein kinase holoenzyme co | 3/1304 | 25/11342 | 0.560762579278969 | 0.999999588263341 | 0.999646356335308 | MNAT1/GTF2H3/GTF2H5 | 3 | FALSE | FALSE |
| robust_up | CC | GO:0022624 | proteasome accessory complex | 3/1304 | 25/11342 | 0.560762579278969 | 0.999999588263341 | 0.999646356335308 | PSMD10/PSMD9/SEM1 | 3 | FALSE | FALSE |
| robust_up | CC | GO:0031526 | brush border membrane | 3/1304 | 25/11342 | 0.560762579278969 | 0.999999588263341 | 0.999646356335308 | PEX19/ABCG2/SLC26A6 | 3 | FALSE | FALSE |
| robust_up | CC | GO:0099524 | postsynaptic cytosol | 3/1304 | 25/11342 | 0.560762579278969 | 0.999999588263341 | 0.999646356335308 | SUMO1/PIN1/UBE2I | 3 | FALSE | FALSE |
| robust_up | CC | GO:0005791 | rough endoplasmic reticulum | 6/1304 | 52/11342 | 0.560898220389337 | 0.999999588263341 | 0.999646356335308 | TMCC1/SEC61A2/RP9/PTGDS/GNRH1/RPS26 | 6 | FALSE | FALSE |
| robust_up | CC | GO:0000159 | protein phosphatase type 2A complex | 2/1304 | 16/11342 | 0.563985145125601 | 0.999999588263341 | 0.999646356335308 | PPP2R2A/PTPA | 2 | FALSE | FALSE |
| robust_up | CC | GO:0005744 | TIM23 mitochondrial import inner membrane translocas | 2/1304 | 16/11342 | 0.563985145125601 | 0.999999588263341 | 0.999646356335308 | PAM16/GRPEL2 | 2 | FALSE | FALSE |
| robust_up | CC | GO:0030014 | CCR4-NOT complex | 2/1304 | 16/11342 | 0.563985145125601 | 0.999999588263341 | 0.999646356335308 | CNOT3/CPEB3 | 2 | FALSE | FALSE |
| robust_up | CC | GO:0030127 | COPII vesicle coat | 2/1304 | 16/11342 | 0.563985145125601 | 0.999999588263341 | 0.999646356335308 | KLHL12/PDCD6 | 2 | FALSE | FALSE |
| robust_up | CC | GO:0045240 | alpha-ketoacid dehydrogenase complex | 2/1304 | 16/11342 | 0.563985145125601 | 0.999999588263341 | 0.999646356335308 | DLD/ABHD11 | 2 | FALSE | FALSE |
| robust_up | CC | GO:0150005 | enzyme activator complex | 2/1304 | 16/11342 | 0.563985145125601 | 0.999999588263341 | 0.999646356335308 | INHBA/LAMTOR4 | 2 | FALSE | FALSE |
| robust_up | CC | GO:0160232 | INTAC complex | 2/1304 | 16/11342 | 0.563985145125601 | 0.999999588263341 | 0.999646356335308 | INTS3/INTS9 | 2 | FALSE | FALSE |
| robust_up | CC | GO:0005758 | mitochondrial intermembrane space | 9/1304 | 79/11342 | 0.564370444969074 | 0.999999588263341 | 0.999646356335308 | GATM/UQCC2/SOD1/CHCHD5/TIMM29/NDUFA8/CHCH[illegible] | 9 | FALSE | FALSE |
| robust_up | CC | GO:0005802 | trans-Golgi network | 24/1304 | 212/11342 | 0.565010330318011 | 0.999999588263341 | 0.999646356335308 | SCAMP5/KIF13A/CLTCL1/SORL1/BICD1/MME/TJAP1/VP | 24 | FALSE | FALSE |
| robust_up | CC | GO:0031970 | organelle envelope lumen | 10/1304 | 88/11342 | 0.565702736260363 | 0.999999588263341 | 0.999646356335308 | SORL1/GATM/UQCC2/SOD1/CHCHD5/TIMM29/NDUFA8 | 10 | FALSE | FALSE |
| robust_up | CC | GO:0098797 | plasma membrane protein complex | 38/1304 | 336/11342 | 0.569798813761663 | 0.999999588263341 | 0.999646356335308 | SCN2B/GRM1/GJA3/LIN7B/ADAM8/ITGA4/SUMO1/SNT[illegible] | 38 | FALSE | FALSE |
| robust_up | CC | GO:0098839 | postsynaptic density membrane | 7/1304 | 62/11342 | 0.579797767024613 | 0.999999588263341 | 0.999646356335308 | ANP32E/GRM1/LIN7B/DLG2/SLC30A1/ADAM22/EPHA7 | 7 | FALSE | FALSE |
| robust_up | CC | GO:0036126 | sperm flagellum | 8/1304 | 71/11342 | 0.579809321381761 | 0.999999588263341 | 0.999646356335308 | ZMYND12/CBY1/SPACA9/CFAP20/KIF9/SLC26A6/BBOF1 | 8 | FALSE | FALSE |
| robust_up | CC | GO:0000307 | cyclin-dependent protein kinase holoenzyme complex | 6/1304 | 53/11342 | 0.580232756652582 | 0.999999588263341 | 0.999646356335308 | CCND1/MNAT1/CCND2/GTF2H3/GTF2H5/CCNB1 | 6 | FALSE | FALSE |
| robust_up | CC | GO:0032588 | trans-Golgi network membrane | 10/1304 | 89/11342 | 0.580633931605047 | 0.999999588263341 | 0.999646356335308 | SCAMP5/KIF13A/VPS52/COG6/ARL1/TMEM79/STX16/A | 10 | FALSE | FALSE |
| robust_up | CC | GO:1905348 | endonuclease complex | 4/1304 | 35/11342 | 0.583699892314457 | 0.999999588263341 | 0.999646356335308 | AGO4/POP5/AGO1/SLX4 | 4 | FALSE | FALSE |
| robust_up | CC | GO:0005689 | U12-type spliceosomal complex | 3/1304 | 26/11342 | 0.588267382398038 | 0.999999588263341 | 0.999646356335308 | LSM7/SF3B6/ZRSR2 | 3 | FALSE | FALSE |
| robust_up | CC | GO:0031430 | M band | 3/1304 | 26/11342 | 0.588267382398038 | 0.999999588263341 | 0.999646356335308 | KCTD6/S100A1/MYOM2 | 3 | FALSE | FALSE |
| robust_up | CC | GO:0097386 | glial cell projection | 3/1304 | 26/11342 | 0.588267382398038 | 0.999999588263341 | 0.999646356335308 | GFAP/CLCN2/CETN2 | 3 | FALSE | FALSE |
| robust_up | CC | GO:0140534 | endoplasmic reticulum protein-containing complex | 12/1304 | 108/11342 | 0.595493684918207 | 0.999999588263341 | 0.999646356335308 | EMC2/HSD17B12/OST4/SEC61A2/TUSC3/SPCS1/B2M/A[illegible] | 12 | FALSE | FALSE |
| robust_up | CC | GO:0030018 | Z disc | 13/1304 | 117/11342 | 0.59581489361679 | 0.999999588263341 | 0.999646356335308 | PDLIM2/HSPB1/FHOD3/NOS1/ITGB1BP2/PGM5/PAK1/S | 13 | FALSE | FALSE |
| robust_up | CC | GO:0000930 | gamma-tubulin complex | 2/1304 | 17/11342 | 0.597868857783791 | 0.999999588263341 | 0.999646356335308 | MZT1/TUBG2 | 2 | FALSE | FALSE |
| robust_up | CC | GO:0005666 | RNA polymerase III complex | 2/1304 | 17/11342 | 0.597868857783791 | 0.999999588263341 | 0.999646356335308 | POLR2L/POLR2F | 2 | FALSE | FALSE |
| robust_up | CC | GO:0005796 | Golgi lumen | 6/1304 | 54/11342 | 0.599126668214209 | 0.999999588263341 | 0.999646356335308 | PODXL2/SOD3/SDC3/AGRN/OGN/F10 | 6 | FALSE | FALSE |
| robust_up | CC | GO:0098576 | lumenal side of membrane | 4/1304 | 36/11342 | 0.606691503014403 | 0.999999588263341 | 0.999646356335308 | PAM16/HLA-B/ALG6/CD74 | 4 | FALSE | FALSE |
| robust_up | CC | GO:1902562 | H4 histone acetyltransferase complex | 4/1304 | 36/11342 | 0.606691503014403 | 0.999999588263341 | 0.999646356335308 | MEAF6/RUVBL1/MBTD1/DMAP1 | 4 | FALSE | FALSE |
| robust_up | CC | GO:0005684 | U2-type spliceosomal complex | 10/1304 | 91/11342 | 0.609790559149579 | 0.999999588263341 | 0.999646356335308 | CCDC12/PPIE/SNRPB2/LSM7/SF3B6/SNRPN/LSM4/SYF2 | 10 | FALSE | FALSE |
| robust_up | CC | GO:0055038 | recycling endosome membrane | 10/1304 | 91/11342 | 0.609790559149579 | 0.999999588263341 | 0.999646356335308 | SCAMP5/SORL1/ACAP1/WASH6P/SLC9A5/B2M/GGA3/T | 10 | FALSE | FALSE |
| robust_up | CC | GO:0099634 | postsynaptic specialization membrane | 8/1304 | 73/11342 | 0.612307867718446 | 0.999999588263341 | 0.999646356335308 | ANP32E/GRM1/LIN7B/P2RX6/DLG2/SLC30A1/ADAM22/ | 8 | FALSE | FALSE |
| robust_up | CC | GO:0031674 | I band | 14/1304 | 128/11342 | 0.620628422121805 | 0.999999588263341 | 0.999646356335308 | PDLIM2/HSPB1/FHOD3/TUFT1/NOS1/ITGB1BP2/PGM5/ | 14 | FALSE | FALSE |
| robust_up | CC | GO:1904949 | ATPase complex | 12/1304 | 110/11342 | 0.621754852431203 | 0.999999588263341 | 0.999646356335308 | ANP32E/PTPA/RUVBL1/MTA3/SMARCE1/ACTR6/MTA1/[illegible] | 12 | FALSE | FALSE |
| robust_up | CC | GO:0005685 | U1 snRNP | 2/1304 | 18/11342 | 0.629731328443514 | 0.999999588263341 | 0.999646356335308 | SNRPB2/SNRPN | 2 | FALSE | FALSE |
| robust_up | CC | GO:0098802 | plasma membrane signaling receptor complex | 11/1304 | 102/11342 | 0.636032160135274 | 0.999999588263341 | 0.999646356335308 | GRM1/ITGA4/TSPAN32/ITGAX/B2M/ACVR2A/CSF2RB/T[illegible] | 11 | FALSE | FALSE |
| robust_up | CC | GO:0071782 | endoplasmic reticulum tubular network | 3/1304 | 28/11342 | 0.639844595536894 | 0.999999588263341 | 0.999646356335308 | REEP4/REEP1/ARV1 | 3 | FALSE | FALSE |
| robust_up | CC | GO:0098553 | lumenal side of endoplasmic reticulum membrane | 3/1304 | 28/11342 | 0.639844595536894 | 0.999999588263341 | 0.999646356335308 | HLA-B/ALG6/CD74 | 3 | FALSE | FALSE |
| robust_up | CC | GO:0030017 | sarcomere | 20/1304 | 184/11342 | 0.640703341312556 | 0.999999588263341 | 0.999646356335308 | PDLIM2/HSPB1/FHOD3/TUFT1/MYL2/TNNI3/TNNI1/NO | 20 | FALSE | FALSE |
| robust_up | CC | GO:0030532 | small nuclear ribonucleoprotein complex | 8/1304 | 75/11342 | 0.643447864118761 | 0.999999588263341 | 0.999646356335308 | SNRPB2/LSM7/SF3B6/DDX39B/SNRPN/LSM4/SF3A2/RB | 8 | FALSE | FALSE |
| robust_up | CC | GO:0060076 | excitatory synapse | 4/1304 | 38/11342 | 0.650267857293011 | 0.999999588263341 | 0.999646356335308 | P2RX6/PLXNC1/BSN/KCNJ3 | 4 | FALSE | FALSE |
| robust_up | CC | GO:0005902 | microvillus | 6/1304 | 57/11342 | 0.652926020029044 | 0.999999588263341 | 0.999646356335308 | JAM3/MYO1F/SPN/BBS2/FSCN1/IFT20 | 6 | FALSE | FALSE |
| robust_up | CC | GO:0043679 | axon terminus | 6/1304 | 57/11342 | 0.652926020029044 | 0.999999588263341 | 0.999646356335308 | NOS1/PENK/GNRH1/SNCA/BIN1/ITGA2 | 6 | FALSE | FALSE |
| robust_up | CC | GO:0043202 | lysosomal lumen | 8/1304 | 76/11342 | 0.658471991487169 | 0.999999588263341 | 0.999646356335308 | CHID1/SDC3/EPDR1/SGSH/AGRN/LGMN/CD74/OGN | 8 | FALSE | FALSE |
| robust_up | CC | GO:0005669 | transcription factor TFIID complex | 3/1304 | 29/11342 | 0.663868200126357 | 0.999999588263341 | 0.999646356335308 | GTF2E1/GTF2H3/GTF2H5 | 3 | FALSE | FALSE |
| robust_up | CC | GO:1990752 | microtubule end | 3/1304 | 29/11342 | 0.663868200126357 | 0.999999588263341 | 0.999646356335308 | SLAIN1/MAPRE3/TBCB | 3 | FALSE | FALSE |
| robust_up | CC | GO:0030134 | COPII-coated ER to Golgi transport vesicle | 8/1304 | 77/11342 | 0.67311664731912 | 0.999999588263341 | 0.999646356335308 | LMAN2L/TMED4/KLHL12/PDCD6/COL7A1/B2M/HLA-B/[illegible] | 8 | FALSE | FALSE |
| robust_up | CC | GO:0034705 | potassium channel complex | 5/1304 | 49/11342 | 0.678463466044634 | 0.999999588263341 | 0.999646356335308 | SUMO1/DLG2/KCNA4/ABCB8/KCNJ3 | 5 | FALSE | FALSE |
| robust_up | CC | GO:0120114 | Sm-like protein family complex | 9/1304 | 87/11342 | 0.682189381752791 | 0.999999588263341 | 0.999646356335308 | SNRPB2/LSM7/SF3B6/DDX39B/SNRPN/LSM4/SMN1/SF3 | 9 | FALSE | FALSE |
| robust_up | CC | GO:0071007 | U2-type catalytic step 2 spliceosome | 3/1304 | 30/11342 | 0.686703959529145 | 0.999999588263341 | 0.999646356335308 | PPIE/SNRPB2/SYF2 | 3 | FALSE | FALSE |
| robust_up | CC | GO:0080008 | Cul4-RING E3 ubiquitin ligase complex | 3/1304 | 30/11342 | 0.686703959529145 | 0.999999588263341 | 0.999646356335308 | CRBN/RBX1/DCAF8 | 3 | FALSE | FALSE |
| robust_up | CC | GO:0005819 | spindle | 37/1304 | 343/11342 | 0.687502748512746 | 0.999999588263341 | 0.999646356335308 | MZT1/HSPB1/UNC119/BEX4/CLTCL1/SKA2/KATNAL2/DY | 37 | FALSE | FALSE |

| set | ONTOLOGY | ID | Description | GeneRatio | BgRatio | pvalue | p.adjust | qvalue | geneID | Count | contains_NPPA | contains_NPPB |
|---|---|---|---|---|---|---|---|---|---|---|---|---|
| robust_up | CC | GO:0000775 | chromosome, centromeric region | 20/1304 | 189/11342 | 0.688331949952961 | 0.999999588263341 | 0.999646356335308 | ORC2/SKA2/NUP43/NUP37/MEAF6/DYNLL1/DCTN6/MA | 20 | FALSE | FALSE |
| robust_up | CC | GO:0005681 | spliceosomal complex | 20/1304 | 189/11342 | 0.688331949952961 | 0.999999588263341 | 0.999646356335308 | TTF2/CCDC12/PPIE/SNRPB2/LSM7/SF3B6/PPWD1/DDX3 | 20 | FALSE | FALSE |
| robust_up | CC | GO:0101031 | protein folding chaperone complex | 4/1304 | 40/11342 | 0.690503561889881 | 0.999999588263341 | 0.999646356335308 | WDR83OS/PFDN2/RUVBL1/PDRG1 | 4 | FALSE | FALSE |
| robust_up | CC | GO:0043025 | neuronal cell body | 33/1304 | 308/11342 | 0.695339638181396 | 0.999999588263341 | 0.999646356335308 | NCDN/SORL1/NPPA/SERPINI1/SLC25A27/THY1/HPN/MN | 33 | TRUE | FALSE |
| robust_up | CC | GO:0048786 | presynaptic active zone | 5/1304 | 50/11342 | 0.695956119193481 | 0.999999588263341 | 0.999646356335308 | BRSK1/CACNA2D2/C1QBP/BSN/PPFIA3 | 5 | FALSE | FALSE |
| robust_up | CC | GO:0071005 | U2-type precatalytic spliceosome | 5/1304 | 50/11342 | 0.695956119193481 | 0.999999588263341 | 0.999646356335308 | SNRPB2/LSM7/LSM4/SF3A2/RBMX2 | 5 | FALSE | FALSE |
| robust_up | CC | GO:0000137 | Golgi cis cisterna | 1/1304 | 10/11342 | 0.705319423498166 | 0.999999588263341 | 0.999646356335308 | NECAB3 | 1 | FALSE | FALSE |
| robust_up | CC | GO:0000813 | ESCRT I complex | 1/1304 | 10/11342 | 0.705319423498166 | 0.999999588263341 | 0.999646356335308 | UBAP1L | 1 | FALSE | FALSE |
| robust_up | CC | GO:0016281 | eukaryotic translation initiation factor 4F complex | 1/1304 | 10/11342 | 0.705319423498166 | 0.999999588263341 | 0.999646356335308 | EIF4A2 | 1 | FALSE | FALSE |
| robust_up | CC | GO:0030123 | AP-3 adaptor complex | 1/1304 | 10/11342 | 0.705319423498166 | 0.999999588263341 | 0.999646356335308 | AP3M2 | 1 | FALSE | FALSE |
| robust_up | CC | GO:0035631 | CD40 receptor complex | 1/1304 | 10/11342 | 0.705319423498166 | 0.999999588263341 | 0.999646356335308 | TRAF2 | 1 | FALSE | FALSE |
| robust_up | CC | GO:0038201 | TOR complex | 1/1304 | 10/11342 | 0.705319423498166 | 0.999999588263341 | 0.999646356335308 | SESN2 | 1 | FALSE | FALSE |
| robust_up | CC | GO:0043218 | compact myelin | 1/1304 | 10/11342 | 0.705319423498166 | 0.999999588263341 | 0.999646356335308 | JAM3 | 1 | FALSE | FALSE |
| robust_up | CC | GO:0072546 | EMC complex | 1/1304 | 10/11342 | 0.705319423498166 | 0.999999588263341 | 0.999646356335308 | EMC2 | 1 | FALSE | FALSE |
| robust_up | CC | GO:1990072 | TRAPPIII protein complex | 1/1304 | 10/11342 | 0.705319423498166 | 0.999999588263341 | 0.999646356335308 | TRAPPC2 | 1 | FALSE | FALSE |
| robust_up | CC | GO:1990877 | FNIP-folliculin RagC/D GAP | 1/1304 | 10/11342 | 0.705319423498166 | 0.999999588263341 | 0.999646356335308 | LAMTOR4 | 1 | FALSE | FALSE |
| robust_up | CC | GO:0005667 | transcription regulator complex | 42/1304 | 391/11342 | 0.706685543601283 | 0.999999588263341 | 0.999646356335308 | HDAC9/CCND1/MAFK/BEX1/STAT4/MED11/TCF7/C1D/R | 42 | FALSE | FALSE |
| robust_up | CC | GO:1902555 | endoribonuclease complex | 3/1304 | 31/11342 | 0.708356893270303 | 0.999999588263341 | 0.999646356335308 | AGO4/POP5/AGO1 | 3 | FALSE | FALSE |
| robust_up | CC | GO:0005930 | axoneme | 7/1304 | 70/11342 | 0.708359972923099 | 0.999999588263341 | 0.999646356335308 | DYNC2LI1/CCDC40/SPACA9/CFAP20/BBOF1/NME5/CCSA | 7 | FALSE | FALSE |
| robust_up | CC | GO:0001750 | photoreceptor outer segment | 4/1304 | 41/11342 | 0.709345447261557 | 0.999999588263341 | 0.999646356335308 | CIB2/NAPEPLD/LYAR/IFT20 | 4 | FALSE | FALSE |
| robust_up | CC | GO:0008076 | voltage-gated potassium channel complex | 4/1304 | 41/11342 | 0.709345447261557 | 0.999999588263341 | 0.999646356335308 | SUMO1/DLG2/KCNA4/KCNJ3 | 4 | FALSE | FALSE |
| robust_up | CC | GO:0005801 | cis-Golgi network | 5/1304 | 51/11342 | 0.712782583765979 | 0.999999588263341 | 0.999646356335308 | MAP6/COPZ2/LIMK2/IFT20/AZIN2 | 5 | FALSE | FALSE |
| robust_up | CC | GO:0012507 | ER to Golgi transport vesicle membrane | 5/1304 | 51/11342 | 0.712782583765979 | 0.999999588263341 | 0.999646356335308 | KLHL12/PDCD6/B2M/HLA-B/CD74 | 5 | FALSE | FALSE |
| robust_up | CC | GO:0071011 | precatalytic spliceosome | 5/1304 | 51/11342 | 0.712782583765979 | 0.999999588263341 | 0.999646356335308 | SNRPB2/LSM7/LSM4/SF3A2/RBMX2 | 5 | FALSE | FALSE |
| robust_up | CC | GO:0031462 | Cul2-RING ubiquitin ligase complex | 2/1304 | 21/11342 | 0.713465852528078 | 0.999999588263341 | 0.999646356335308 | ZSWIM5/RBX1 | 2 | FALSE | FALSE |
| robust_up | CC | GO:0016528 | sarcoplasm | 8/1304 | 80/11342 | 0.714688870994088 | 0.999999588263341 | 0.999646356335308 | CAMK2B/NOS1/S100A1/NOL3/MEF2C/CHERP/CTHRC1/A | 8 | FALSE | FALSE |
| robust_up | CC | GO:0016529 | sarcoplasmic reticulum | 6/1304 | 61/11342 | 0.717337124537076 | 0.999999588263341 | 0.999646356335308 | CAMK2B/NOS1/S100A1/NOL3/CHERP/ATP2A3 | 6 | FALSE | FALSE |
| robust_up | CC | GO:0030424 | axon | 46/1304 | 429/11342 | 0.718272206185988 | 0.999999588263341 | 0.999646356335308 | SCN2B/HSPB1/THY1/BRSK1/MAP6/IGHMBP2/DYNLL1/A | 46 | FALSE | FALSE |
| robust_up | CC | GO:0097014 | ciliary plasm | 7/1304 | 71/11342 | 0.722420200435433 | 0.999999588263341 | 0.999646356335308 | DYNC2LI1/CCDC40/SPACA9/CFAP20/BBOF1/NME5/CCSA | 7 | FALSE | FALSE |
| robust_up | CC | GO:0030140 | trans-Golgi network transport vesicle | 3/1304 | 32/11342 | 0.728840834350603 | 0.999999588263341 | 0.999646356335308 | CLTCL1/RASSF9/AP4B1 | 3 | FALSE | FALSE |
| robust_up | CC | GO:0019005 | SCF ubiquitin ligase complex | 5/1304 | 52/11342 | 0.728940494763494 | 0.999999588263341 | 0.999646356335308 | FBXO4/DMAC2/FBXL6/RBX1/SKP2 | 5 | FALSE | FALSE |
| robust_up | CC | GO:0005732 | sno(s)RNA-containing ribonucleoprotein complex | 2/1304 | 22/11342 | 0.737611456413155 | 0.999999588263341 | 0.999646356335308 | POP5/GAR1 | 2 | FALSE | FALSE |
| robust_up | CC | GO:0005849 | mRNA cleavage factor complex | 2/1304 | 22/11342 | 0.737611456413155 | 0.999999588263341 | 0.999646356335308 | PIP5K1A/CSTF3 | 2 | FALSE | FALSE |
| robust_up | CC | GO:0030137 | COPI-coated vesicle | 2/1304 | 22/11342 | 0.737611456413155 | 0.999999588263341 | 0.999646356335308 | COPZ2/BNIP1 | 2 | FALSE | FALSE |
| robust_up | CC | GO:0030677 | ribonuclease P complex | 1/1304 | 11/11342 | 0.739229013310943 | 0.999999588263341 | 0.999646356335308 | POP5 | 1 | FALSE | FALSE |
| robust_up | CC | GO:0030877 | beta-catenin destruction complex | 1/1304 | 11/11342 | 0.739229013310943 | 0.999999588263341 | 0.999646356335308 | DACT1 | 1 | FALSE | FALSE |
| robust_up | CC | GO:0031074 | nucleocytoplasmic transport complex | 1/1304 | 11/11342 | 0.739229013310943 | 0.999999588263341 | 0.999646356335308 | SNUPN | 1 | FALSE | FALSE |
| robust_up | CC | GO:0032797 | SMN complex | 1/1304 | 11/11342 | 0.739229013310943 | 0.999999588263341 | 0.999646356335308 | SMN1 | 1 | FALSE | FALSE |
| robust_up | CC | GO:0042555 | MCM complex | 1/1304 | 11/11342 | 0.739229013310943 | 0.999999588263341 | 0.999646356335308 | MCM6 | 1 | FALSE | FALSE |
| robust_up | CC | GO:0044666 | MLL3/4 complex | 1/1304 | 11/11342 | 0.739229013310943 | 0.999999588263341 | 0.999646356335308 | PAXIP1 | 1 | FALSE | FALSE |
| robust_up | CC | GO:0097470 | ribbon synapse | 1/1304 | 11/11342 | 0.739229013310943 | 0.999999588263341 | 0.999646356335308 | BSN | 1 | FALSE | FALSE |
| robust_up | CC | GO:0099092 | postsynaptic density, intracellular component | 1/1304 | 11/11342 | 0.739229013310943 | 0.999999588263341 | 0.999646356335308 | SLC30A1 | 1 | FALSE | FALSE |
| robust_up | CC | GO:0106068 | SUMO ligase complex | 1/1304 | 11/11342 | 0.739229013310943 | 0.999999588263341 | 0.999646356335308 | UBE2I | 1 | FALSE | FALSE |
| robust_up | CC | GO:1902773 | GTPase activator complex | 1/1304 | 11/11342 | 0.739229013310943 | 0.999999588263341 | 0.999646356335308 | LAMTOR4 | 1 | FALSE | FALSE |
| robust_up | CC | GO:1990909 | Wnt signalosome | 1/1304 | 11/11342 | 0.739229013310943 | 0.999999588263341 | 0.999646356335308 | FZD1 | 1 | FALSE | FALSE |
| robust_up | CC | GO:0043235 | receptor complex | 23/1304 | 223/11342 | 0.742354813542863 | 0.999999588263341 | 0.999646356335308 | GRM1/ITGA4/TRPV3/P2RX6/PLXNC1/TSPAN32/PLXDC1/ | 23 | FALSE | FALSE |
| robust_up | CC | GO:0009295 | nucleoid | 4/1304 | 43/11342 | 0.744482062444284 | 0.999999588263341 | 0.999646356335308 | UQCC2/TFB1M/MTERF1/POLG2 | 4 | FALSE | FALSE |
| robust_up | CC | GO:0042645 | mitochondrial nucleoid | 4/1304 | 43/11342 | 0.744482062444284 | 0.999999588263341 | 0.999646356335308 | UQCC2/TFB1M/MTERF1/POLG2 | 4 | FALSE | FALSE |
| robust_up | CC | GO:0034704 | calcium channel complex | 3/1304 | 33/11342 | 0.748176998573199 | 0.999999588263341 | 0.999646356335308 | PTPA/CACNA2D2/CACNB3 | 3 | FALSE | FALSE |
| robust_up | CC | GO:0034703 | cation channel complex | 9/1304 | 93/11342 | 0.756443469131938 | 0.999999588263341 | 0.999646356335308 | SCN2B/SUMO1/PTPA/CACNA2D2/DLG2/KCNA4/ABCB8/ | 9 | FALSE | FALSE |
| robust_up | CC | GO:0000803 | sex chromosome | 2/1304 | 23/11342 | 0.759997433671506 | 0.999999588263341 | 0.999646356335308 | SUMO1/MAEL | 2 | FALSE | FALSE |
| robust_up | CC | GO:0030131 | clathrin adaptor complex | 2/1304 | 23/11342 | 0.759997433671506 | 0.999999588263341 | 0.999646356335308 | AP3M2/AP4B1 | 2 | FALSE | FALSE |
| robust_up | CC | GO:0044217 | other organism part | 2/1304 | 23/11342 | 0.759997433671506 | 0.999999588263341 | 0.999646356335308 | GBP1/IFIT1 | 2 | FALSE | FALSE |
| robust_up | CC | GO:0005771 | multivesicular body | 4/1304 | 44/11342 | 0.760793131774107 | 0.999999588263341 | 0.999646356335308 | GIMAP5/SORL1/TMEM9/CD74 | 4 | FALSE | FALSE |
| robust_up | CC | GO:0030660 | Golgi-associated vesicle membrane | 4/1304 | 44/11342 | 0.760793131774107 | 0.999999588263341 | 0.999646356335308 | CLTCL1/COPZ2/RASSF9/AP4B1 | 4 | FALSE | FALSE |
| robust_up | CC | GO:0071013 | catalytic step 2 spliceosome | 8/1304 | 84/11342 | 0.764428827742349 | 0.999999588263341 | 0.999646356335308 | PPIE/SNRPB2/LSM7/PPWD1/PPIL3/SNRPN/SYF2/SF3A2 | 8 | FALSE | FALSE |
| robust_up | CC | GO:0035580 | specific granule lumen | 3/1304 | 34/11342 | 0.766392690160008 | 0.999999588263341 | 0.999646356335308 | QPCT/B2M/ACAA1 | 3 | FALSE | FALSE |
| robust_up | CC | GO:0098533 | ATPase dependent transmembrane transport complex | 3/1304 | 34/11342 | 0.766392690160008 | 0.999999588263341 | 0.999646356335308 | ABCB8/FXYD1/ATP1A3 | 3 | FALSE | FALSE |
| robust_up | CC | GO:0098552 | side of membrane | 41/1304 | 392/11342 | 0.766495713250381 | 0.999999588263341 | 0.999646356335308 | SELL/RGS2/THY1/TNFRSF4/SPN/GFAP/CXCL9/PAM16/PT | 41 | FALSE | FALSE |
| robust_up | CC | GO:0001931 | uropod | 1/1304 | 12/11342 | 0.769239194816771 | 0.999999588263341 | 0.999646356335308 | SPN | 1 | FALSE | FALSE |
| robust_up | CC | GO:0030126 | COPI vesicle coat | 1/1304 | 12/11342 | 0.769239194816771 | 0.999999588263341 | 0.999646356335308 | COPZ2 | 1 | FALSE | FALSE |
| robust_up | CC | GO:0030897 | HOPS complex | 1/1304 | 12/11342 | 0.769239194816771 | 0.999999588263341 | 0.999646356335308 | VPS8 | 1 | FALSE | FALSE |

| set | ONTOLOGY | ID | Description | GeneRatio | BgRatio | pvalue | p.adjust | qvalue | geneID | Count | contains_NPPA | contains_NPPB |
|---|---|---|---|---|---|---|---|---|---|---|---|---|
| robust_up | CC | GO:0033162 | melanosome membrane | 1/1304 | 12/11342 | 0.769239194816771 | 0.999999588263341 | 0.999646356335308 | TYRP1 | 1 | FALSE | FALSE |
| robust_up | CC | GO:0034706 | sodium channel complex | 1/1304 | 12/11342 | 0.769239194816771 | 0.999999588263341 | 0.999646356335308 | SCN2B | 1 | FALSE | FALSE |
| robust_up | CC | GO:0034709 | methylosome | 1/1304 | 12/11342 | 0.769239194816771 | 0.999999588263341 | 0.999646356335308 | PRMT1 | 1 | FALSE | FALSE |
| robust_up | CC | GO:0044305 | calyx of Held | 1/1304 | 12/11342 | 0.769239194816771 | 0.999999588263341 | 0.999646356335308 | NOS1 | 1 | FALSE | FALSE |
| robust_up | CC | GO:0045009 | chitosome | 1/1304 | 12/11342 | 0.769239194816771 | 0.999999588263341 | 0.999646356335308 | TYRP1 | 1 | FALSE | FALSE |
| robust_up | CC | GO:0045275 | respiratory chain complex III | 1/1304 | 12/11342 | 0.769239194816771 | 0.999999588263341 | 0.999646356335308 | UQCRQ | 1 | FALSE | FALSE |
| robust_up | CC | GO:0071682 | endocytic vesicle lumen | 1/1304 | 12/11342 | 0.769239194816771 | 0.999999588263341 | 0.999646356335308 | APOA1 | 1 | FALSE | FALSE |
| robust_up | CC | GO:0090741 | pigment granule membrane | 1/1304 | 12/11342 | 0.769239194816771 | 0.999999588263341 | 0.999646356335308 | TYRP1 | 1 | FALSE | FALSE |
| robust_up | CC | GO:0097504 | Gemini of Cajal bodies | 1/1304 | 12/11342 | 0.769239194816771 | 0.999999588263341 | 0.999646356335308 | SMN1 | 1 | FALSE | FALSE |
| robust_up | CC | GO:0098985 | asymmetric, glutamatergic, excitatory synapse | 1/1304 | 12/11342 | 0.769239194816771 | 0.999999588263341 | 0.999646356335308 | PLXNC1 | 1 | FALSE | FALSE |
| robust_up | CC | GO:0106139 | symbiont cell surface | 1/1304 | 12/11342 | 0.769239194816771 | 0.999999588263341 | 0.999646356335308 | GBP1 | 1 | FALSE | FALSE |
| robust_up | CC | GO:1990907 | beta-catenin-TCF complex | 1/1304 | 12/11342 | 0.769239194816771 | 0.999999588263341 | 0.999646356335308 | TCF7 | 1 | FALSE | FALSE |
| robust_up | CC | GO:0045178 | basal part of cell | 20/1304 | 199/11342 | 0.772090842060937 | 0.999999588263341 | 0.999646356335308 | LIN7B/EPB41/SLC6A13/DLG2/CLCN2/SLC43A2/SLC30A | 20 | FALSE | FALSE |
| robust_up | CC | GO:0045111 | intermediate filament cytoskeleton | 6/1304 | 65/11342 | 0.772979828973808 | 0.999999588263341 | 0.999646356335308 | GFAP/DDX60/IFFO1/PHLDB2/SYNC/CLK3 | 6 | FALSE | FALSE |
| robust_up | CC | GO:0036019 | endolysosome | 2/1304 | 24/11342 | 0.780708899053643 | 0.999999588263341 | 0.999646356335308 | TPCN1/LGMN | 2 | FALSE | FALSE |
| robust_up | CC | GO:0099523 | presynaptic cytosol | 2/1304 | 24/11342 | 0.780708899053643 | 0.999999588263341 | 0.999646356335308 | SUMO1/UBE2I | 2 | FALSE | FALSE |
| robust_up | CC | GO:0061695 | transferase complex, transferring phosphorus-containin | 25/1304 | 247/11342 | 0.781328961294501 | 0.999999588263341 | 0.999646356335308 | PRKACB/CCND1/TUFT1/PRKAR2B/PFKL/MNAT1/GTF2E1/ | 25 | FALSE | FALSE |
| robust_up | CC | GO:0046540 | U4/U6 x U5 tri-snRNP complex | 3/1304 | 35/11342 | 0.783520139958028 | 0.999999588263341 | 0.999646356335308 | LSM7/SNRPN/LSM4 | 3 | FALSE | FALSE |
| robust_up | CC | GO:0097526 | spliceosomal tri-snRNP complex | 3/1304 | 35/11342 | 0.783520139958028 | 0.999999588263341 | 0.999646356335308 | LSM7/SNRPN/LSM4 | 3 | FALSE | FALSE |
| robust_up | CC | GO:0005798 | Golgi-associated vesicle | 7/1304 | 76/11342 | 0.785678385167009 | 0.999999588263341 | 0.999646356335308 | CLTCL1/MAP6/COPZ2/RASSF9/BNIP1/GNRH1/AP4B1 | 7 | FALSE | FALSE |
| robust_up | CC | GO:0005811 | lipid droplet | 8/1304 | 86/11342 | 0.786839540997466 | 0.999999588263341 | 0.999646356335308 | GIMAP2/GAPDH/PNPLA4/C18orf32/CHKA/HSD3B7/RSA[illegible] | 8 | FALSE | FALSE |
| robust_up | CC | GO:0030016 | myofibril | 20/1304 | 201/11342 | 0.786873836432043 | 0.999999588263341 | 0.999646356335308 | PDLIM2/HSPB1/FHOD3/TUFT1/MYL2/TNNI3/TNNI1/NO | 20 | FALSE | FALSE |
| robust_up | CC | GO:0015934 | large ribosomal subunit | 10/1304 | 106/11342 | 0.790946298623062 | 0.999999588263341 | 0.999646356335308 | ZCCHC17/MRPL46/MRPL10/MRPL45/MRPL30/MRPL2/R | 10 | FALSE | FALSE |
| robust_up | CC | GO:0002116 | semaphorin receptor complex | 1/1304 | 13/11342 | 0.795798073012616 | 0.999999588263341 | 0.999646356335308 | PLXNC1 | 1 | FALSE | FALSE |
| robust_up | CC | GO:0030008 | TRAPP complex | 1/1304 | 13/11342 | 0.795798073012616 | 0.999999588263341 | 0.999646356335308 | TRAPPC2 | 1 | FALSE | FALSE |
| robust_up | CC | GO:0031254 | cell trailing edge | 1/1304 | 13/11342 | 0.795798073012616 | 0.999999588263341 | 0.999646356335308 | SPN | 1 | FALSE | FALSE |
| robust_up | CC | GO:0031616 | spindle pole centrosome | 1/1304 | 13/11342 | 0.795798073012616 | 0.999999588263341 | 0.999646356335308 | SPOUT1 | 1 | FALSE | FALSE |
| robust_up | CC | GO:0034518 | RNA cap binding complex | 1/1304 | 13/11342 | 0.795798073012616 | 0.999999588263341 | 0.999646356335308 | EIF4A2 | 1 | FALSE | FALSE |
| robust_up | CC | GO:0035060 | brahma complex | 1/1304 | 13/11342 | 0.795798073012616 | 0.999999588263341 | 0.999646356335308 | SMARCE1 | 1 | FALSE | FALSE |
| robust_up | CC | GO:0048188 | Set1C/COMPASS complex | 1/1304 | 13/11342 | 0.795798073012616 | 0.999999588263341 | 0.999646356335308 | BOD1 | 1 | FALSE | FALSE |
| robust_up | CC | GO:0072379 | ER membrane insertion complex | 1/1304 | 13/11342 | 0.795798073012616 | 0.999999588263341 | 0.999646356335308 | WDR83OS | 1 | FALSE | FALSE |
| robust_up | CC | GO:1990229 | iron-sulfur cluster assembly complex | 1/1304 | 13/11342 | 0.795798073012616 | 0.999999588263341 | 0.999646356335308 | ISCA2 | 1 | FALSE | FALSE |
| robust_up | CC | GO:0043209 | myelin sheath | 3/1304 | 36/11342 | 0.799595470589267 | 0.999999588263341 | 0.999646356335308 | JAM3/CLCN2/SERINC5 | 3 | FALSE | FALSE |
| robust_up | CC | GO:0099522 | cytosolic region | 3/1304 | 36/11342 | 0.799595470589267 | 0.999999588263341 | 0.999646356335308 | SUMO1/PIN1/UBE2I | 3 | FALSE | FALSE |
| robust_up | CC | GO:0051233 | spindle midzone | 2/1304 | 25/11342 | 0.799834665990571 | 0.999999588263341 | 0.999646356335308 | UNC119/MAPRE3 | 2 | FALSE | FALSE |
| robust_up | CC | GO:0044232 | organelle membrane contact site | 4/1304 | 47/11342 | 0.804874002458911 | 0.999999588263341 | 0.999646356335308 | TMCC1/APOO/CHCHD6/MBOAT7 | 4 | FALSE | FALSE |
| robust_up | CC | GO:0001725 | stress fiber | 7/1304 | 78/11342 | 0.807736455142895 | 0.999999588263341 | 0.999646356335308 | PDLIM2/GAS2/EVL/PGM5/FSCN1/PPP1R12B/LIMCH1 | 7 | FALSE | FALSE |
| robust_up | CC | GO:0097517 | contractile actin filament bundle | 7/1304 | 78/11342 | 0.807736455142895 | 0.999999588263341 | 0.999646356335308 | PDLIM2/GAS2/EVL/PGM5/FSCN1/PPP1R12B/LIMCH1 | 7 | FALSE | FALSE |
| robust_up | CC | GO:1902554 | serine/threonine protein kinase complex | 11/1304 | 118/11342 | 0.811321985344339 | 0.999999588263341 | 0.999646356335308 | PRKACB/CCND1/PRKAR2B/MNAT1/CCND2/SESN2/ACVR | 11 | FALSE | FALSE |
| robust_up | CC | GO:0005903 | brush border | 5/1304 | 58/11342 | 0.812102537091363 | 0.999999588263341 | 0.999646356335308 | NPPA/PEX19/MME/ABCG2/SLC26A6 | 5 | TRUE | FALSE |
| robust_up | CC | GO:0032154 | cleavage furrow | 3/1304 | 37/11342 | 0.814657781560951 | 0.999999588263341 | 0.999646356335308 | MEN1/HMCN2/DCTN3 | 3 | FALSE | FALSE |
| robust_up | CC | GO:0005721 | pericentric heterochromatin | 2/1304 | 26/11342 | 0.817465272956615 | 0.999999588263341 | 0.999646356335308 | IKZF1/KMT5C | 2 | FALSE | FALSE |
| robust_up | CC | GO:0034708 | methyltransferase complex | 9/1304 | 99/11342 | 0.817654694239347 | 0.999999588263341 | 0.999646356335308 | HDAC9/PELP1/RUVBL1/PRMT1/MEN1/PHF19/BOD1/IN[illegible] | 9 | FALSE | FALSE |
| robust_up | CC | GO:0031461 | cullin-RING ubiquitin ligase complex | 17/1304 | 177/11342 | 0.818630107490747 | 0.999999588263341 | 0.999646356335308 | ZSWIM5/KLHL12/KLHL13/CRBN/KLHL6/FBXO4/DMAC2/[illegible] | 17 | FALSE | FALSE |
| robust_up | CC | GO:0000145 | exocyst | 1/1304 | 14/11342 | 0.819302293402019 | 0.999999588263341 | 0.999646356335308 | EXOC3L1 | 1 | FALSE | FALSE |
| robust_up | CC | GO:0000974 | Prp19 complex | 1/1304 | 14/11342 | 0.819302293402019 | 0.999999588263341 | 0.999646356335308 | SYF2 | 1 | FALSE | FALSE |
| robust_up | CC | GO:0030130 | clathrin coat of trans-Golgi network vesicle | 1/1304 | 14/11342 | 0.819302293402019 | 0.999999588263341 | 0.999646356335308 | CLTCL1 | 1 | FALSE | FALSE |
| robust_up | CC | GO:0032982 | myosin filament | 1/1304 | 14/11342 | 0.819302293402019 | 0.999999588263341 | 0.999646356335308 | MYOM2 | 1 | FALSE | FALSE |
| robust_up | CC | GO:0035098 | ESC/E(Z) complex | 1/1304 | 14/11342 | 0.819302293402019 | 0.999999588263341 | 0.999646356335308 | PHF19 | 1 | FALSE | FALSE |
| robust_up | CC | GO:0042827 | platelet dense granule | 1/1304 | 14/11342 | 0.819302293402019 | 0.999999588263341 | 0.999646356335308 | HPS4 | 1 | FALSE | FALSE |
| robust_up | CC | GO:0071564 | npBAF complex | 1/1304 | 14/11342 | 0.819302293402019 | 0.999999588263341 | 0.999646356335308 | SMARCE1 | 1 | FALSE | FALSE |
| robust_up | CC | GO:0071565 | nBAF complex | 1/1304 | 14/11342 | 0.819302293402019 | 0.999999588263341 | 0.999646356335308 | SMARCE1 | 1 | FALSE | FALSE |
| robust_up | CC | GO:0090571 | RNA polymerase II transcription repressor complex | 1/1304 | 14/11342 | 0.819302293402019 | 0.999999588263341 | 0.999646356335308 | BIN1 | 1 | FALSE | FALSE |
| robust_up | CC | GO:1905370 | serine-type endopeptidase complex | 1/1304 | 14/11342 | 0.819302293402019 | 0.999999588263341 | 0.999646356335308 | SPCS1 | 1 | FALSE | FALSE |
| robust_up | CC | GO:0045211 | postsynaptic membrane | 15/1304 | 159/11342 | 0.827478452096421 | 0.999999588263341 | 0.999646356335308 | ANP32E/GRM1/LIN7B/P2RX6/DLG2/SLC9A5/CLCN2/NA | 15 | FALSE | FALSE |
| robust_up | CC | GO:1902911 | protein kinase complex | 12/1304 | 130/11342 | 0.829220144456337 | 0.999999588263341 | 0.999646356335308 | PRKACB/CCND1/PRKAR2B/MNAT1/CCND2/SESN2/ACVR | 12 | FALSE | FALSE |
| robust_up | CC | GO:0016234 | inclusion body | 5/1304 | 60/11342 | 0.834823323916026 | 0.999999588263341 | 0.999646356335308 | PABPN1/ATXN1/CLU/DNAJB2/SNCA | 5 | FALSE | FALSE |
| robust_up | CC | GO:0045334 | clathrin-coated endocytic vesicle | 5/1304 | 60/11342 | 0.834823323916026 | 0.999999588263341 | 0.999646356335308 | TYRP1/CLTCL1/FZD2/CHRM2/CD74 | 5 | FALSE | FALSE |
| robust_up | CC | GO:0000932 | P-body | 7/1304 | 81/11342 | 0.837491079214727 | 0.999999588263341 | 0.999646356335308 | AGO4/AGO1/CNOT3/LSM4/POLR2G/PSMA2/DCP2 | 7 | FALSE | FALSE |
| robust_up | CC | GO:0043292 | contractile muscle fiber | 20/1304 | 209/11342 | 0.83935315568729 | 0.999999588263341 | 0.999646356335308 | PDLIM2/HSPB1/FHOD3/TUFT1/MYL2/TNNI3/TNNI1/NO | 20 | FALSE | FALSE |
| robust_up | CC | GO:0000176 | nuclear exosome (RNase complex) | 1/1304 | 15/11342 | 0.840102947480742 | 0.999999588263341 | 0.999646356335308 | C1D | 1 | FALSE | FALSE |
| robust_up | CC | GO:0001533 | cornified envelope | 1/1304 | 15/11342 | 0.840102947480742 | 0.999999588263341 | 0.999646356335308 | HSPB1 | 1 | FALSE | FALSE |

| set | ONTOLOGY | ID | Description | GeneRatio | BgRatio | pvalue | p.adjust | qvalue | geneID | Count | contains_NPPA | contains_NPPB |
|---|---|---|---|---|---|---|---|---|---|---|---|---|
| robust_up | CC | GO:0016342 | catenin complex | 1/1304 | 15/11342 | 0.840102947480742 | 0.999999588263341 | 0.999646356335308 | CDH24 | 1 | FALSE | FALSE |
| robust_up | CC | GO:0030687 | preribosome, large subunit precursor | 1/1304 | 15/11342 | 0.840102947480742 | 0.999999588263341 | 0.999646356335308 | NSA2 | 1 | FALSE | FALSE |
| robust_up | CC | GO:0031092 | platelet alpha granule membrane | 1/1304 | 15/11342 | 0.840102947480742 | 0.999999588263341 | 0.999646356335308 | SNCA | 1 | FALSE | FALSE |
| robust_up | CC | GO:0031466 | Cul5-RING ubiquitin ligase complex | 1/1304 | 15/11342 | 0.840102947480742 | 0.999999588263341 | 0.999646356335308 | RBX1 | 1 | FALSE | FALSE |
| robust_up | CC | GO:0043034 | costamere | 1/1304 | 15/11342 | 0.840102947480742 | 0.999999588263341 | 0.999646356335308 | PGM5 | 1 | FALSE | FALSE |
| robust_up | CC | GO:0071203 | WASH complex | 1/1304 | 15/11342 | 0.840102947480742 | 0.999999588263341 | 0.999646356335308 | WASH6P | 1 | FALSE | FALSE |
| robust_up | CC | GO:0098685 | Schaffer collateral - CA1 synapse | 6/1304 | 71/11342 | 0.840433787655643 | 0.999999588263341 | 0.999646356335308 | GRM1/SLC30A1/EPHA7/PTN/BSN/UBE2I | 6 | FALSE | FALSE |
| robust_up | CC | GO:0005882 | intermediate filament | 3/1304 | 39/11342 | 0.841909914184565 | 0.999999588263341 | 0.999646356335308 | GFAP/IFFO1/SYNC | 3 | FALSE | FALSE |
| robust_up | CC | GO:0030669 | clathrin-coated endocytic vesicle membrane | 4/1304 | 51/11342 | 0.85312025536055 | 0.999999588263341 | 0.999646356335308 | TYRP1/FZD2/CHRM2/CD74 | 4 | FALSE | FALSE |
| robust_up | CC | GO:0031201 | SNARE complex | 3/1304 | 40/11342 | 0.854186104911161 | 0.999999588263341 | 0.999646356335308 | BNIP1/STX16/NAPB | 3 | FALSE | FALSE |
| robust_up | CC | GO:0032153 | cell division site | 3/1304 | 40/11342 | 0.854186104911161 | 0.999999588263341 | 0.999646356335308 | MEN1/HMCN2/DCTN3 | 3 | FALSE | FALSE |
| robust_up | CC | GO:0101003 | ficolin-1-rich granule membrane | 3/1304 | 40/11342 | 0.854186104911161 | 0.999999588263341 | 0.999646356335308 | DYNLL1/ADAM8/ITGAX | 3 | FALSE | FALSE |
| robust_up | CC | GO:0098982 | GABA-ergic synapse | 5/1304 | 62/11342 | 0.855246468310828 | 0.999999588263341 | 0.999646356335308 | AP3M2/CACNA2D2/C1QBP/BSN/PCDH17 | 5 | FALSE | FALSE |
| robust_up | CC | GO:0030658 | transport vesicle membrane | 16/1304 | 173/11342 | 0.85531368112408 | 0.999999588263341 | 0.999646356335308 | SCAMP5/ANP32E/CLTCL1/SORL1/KLHL12/MAP6/RASSF9 | 16 | FALSE | FALSE |
| robust_up | CC | GO:0030663 | COPI-coated vesicle membrane | 1/1304 | 16/11342 | 0.858510800971085 | 0.999999588263341 | 0.999646356335308 | COPZ2 | 1 | FALSE | FALSE |
| robust_up | CC | GO:0035102 | PRC1 complex | 1/1304 | 16/11342 | 0.858510800971085 | 0.999999588263341 | 0.999646356335308 | CBX8 | 1 | FALSE | FALSE |
| robust_up | CC | GO:0090443 | FAR/SIN/STRIPAK complex | 1/1304 | 16/11342 | 0.858510800971085 | 0.999999588263341 | 0.999646356335308 | STRIP2 | 1 | FALSE | FALSE |
| robust_up | CC | GO:0099091 | postsynaptic specialization, intracellular component | 1/1304 | 16/11342 | 0.858510800971085 | 0.999999588263341 | 0.999646356335308 | SLC30A1 | 1 | FALSE | FALSE |
| robust_up | CC | GO:0099243 | extrinsic component of synaptic membrane | 1/1304 | 16/11342 | 0.858510800971085 | 0.999999588263341 | 0.999646356335308 | SARM1 | 1 | FALSE | FALSE |
| robust_up | CC | GO:0043198 | dendritic shaft | 2/1304 | 29/11342 | 0.8622867455363 | 0.999999588263341 | 0.999646356335308 | PRKAR2B/FUBP3 | 2 | FALSE | FALSE |
| robust_up | CC | GO:0098686 | hippocampal mossy fiber to CA3 synapse | 2/1304 | 29/11342 | 0.8622867455363 | 0.999999588263341 | 0.999646356335308 | NAPEPLD/EPHA7 | 2 | FALSE | FALSE |
| robust_up | CC | GO:0009925 | basal plasma membrane | 17/1304 | 184/11342 | 0.862493378123367 | 0.999999588263341 | 0.999646356335308 | LIN7B/EPB41/SLC6A13/DLG2/CLCN2/SLC43A2/SLC30A1 | 17 | FALSE | FALSE |
| robust_up | CC | GO:0032432 | actin filament bundle | 7/1304 | 84/11342 | 0.863460211280757 | 0.999999588263341 | 0.999646356335308 | PDLIM2/GAS2/EVL/PGM5/FSCN1/PPP1R12B/LIMCH1 | 7 | FALSE | FALSE |
| robust_up | CC | GO:0042641 | actomyosin | 7/1304 | 84/11342 | 0.863460211280757 | 0.999999588263341 | 0.999646356335308 | PDLIM2/GAS2/EVL/PGM5/FSCN1/PPP1R12B/LIMCH1 | 7 | FALSE | FALSE |
| robust_up | CC | GO:0005876 | spindle microtubule | 5/1304 | 63/11342 | 0.864642023104985 | 0.999999588263341 | 0.999646356335308 | SKA2/MAPRE3/TUBG2/BOD1/CCSAP | 5 | FALSE | FALSE |
| robust_up | CC | GO:0098791 | Golgi apparatus subcompartment | 29/1304 | 300/11342 | 0.865392430433977 | 0.999999588263341 | 0.999646356335308 | SCAMP5/KIF13A/VRK1/CLTCL1/SORL1/BICD1/MME/TJA | 29 | FALSE | FALSE |
| robust_up | CC | GO:0030118 | clathrin coat | 3/1304 | 41/11342 | 0.865620893672971 | 0.999999588263341 | 0.999646356335308 | CLTCL1/AP3M2/AP4B1 | 3 | FALSE | FALSE |
| robust_up | CC | GO:0044297 | cell body | 35/1304 | 357/11342 | 0.866242490859455 | 0.999999588263341 | 0.999646356335308 | NCDN/SORL1/NPPA/SERPINI1/SLC25A27/THY1/GFAP/H | 35 | TRUE | FALSE |
| robust_up | CC | GO:0030425 | dendrite | 41/1304 | 415/11342 | 0.87223805544812 | 0.999999588263341 | 0.999646356335308 | NCDN/GRM1/TMEM222/THY1/MAP6/MME/HOMER2/P | 41 | FALSE | FALSE |
| robust_up | CC | GO:0097447 | dendritic tree | 41/1304 | 415/11342 | 0.87223805544812 | 0.999999588263341 | 0.999646356335308 | NCDN/GRM1/TMEM222/THY1/MAP6/MME/HOMER2/P | 41 | FALSE | FALSE |
| robust_up | CC | GO:0005847 | mRNA cleavage and polyadenylation specificity factor c | 1/1304 | 17/11342 | 0.87480092242029 | 0.999999588263341 | 0.999646356335308 | PIP5K1A | 1 | FALSE | FALSE |
| robust_up | CC | GO:0033276 | transcription factor TFTC complex | 1/1304 | 17/11342 | 0.87480092242029 | 0.999999588263341 | 0.999646356335308 | TADA3 | 1 | FALSE | FALSE |
| robust_up | CC | GO:0031519 | PcG protein complex | 3/1304 | 42/11342 | 0.876258171954091 | 0.999999588263341 | 0.999646356335308 | CBX8/KDM2B/PHF19 | 3 | FALSE | FALSE |
| robust_up | CC | GO:0098562 | cytoplasmic side of membrane | 14/1304 | 157/11342 | 0.876841308129341 | 0.999999588263341 | 0.999646356335308 | RGS2/GFAP/PTPRC/GNA14/PGM5/BORCS7/ALG14/GNR[illegible] | 14 | FALSE | FALSE |
| robust_up | CC | GO:1902493 | acetyltransferase complex | 8/1304 | 97/11342 | 0.882510799132072 | 0.999999588263341 | 0.999646356335308 | MEAF6/DLD/RUVBL1/NAA10/MBIP/TADA3/MBTD1/DM | 8 | FALSE | FALSE |
| robust_up | CC | GO:0000791 | euchromatin | 3/1304 | 43/11342 | 0.886141380167327 | 0.999999588263341 | 0.999646356335308 | ESR1/PELP1/TCF3 | 3 | FALSE | FALSE |
| robust_up | CC | GO:0000314 | organellar small ribosomal subunit | 2/1304 | 31/11342 | 0.886309164821201 | 0.999999588263341 | 0.999646356335308 | MRPS21/MRPS14 | 2 | FALSE | FALSE |
| robust_up | CC | GO:0005763 | mitochondrial small ribosomal subunit | 2/1304 | 31/11342 | 0.886309164821201 | 0.999999588263341 | 0.999646356335308 | MRPS21/MRPS14 | 2 | FALSE | FALSE |
| robust_up | CC | GO:0090533 | cation-transporting ATPase complex | 2/1304 | 31/11342 | 0.886309164821201 | 0.999999588263341 | 0.999646356335308 | FXYD1/ATP1A3 | 2 | FALSE | FALSE |
| robust_up | CC | GO:0150034 | distal axon | 16/1304 | 179/11342 | 0.887989358049089 | 0.999999588263341 | 0.999646356335308 | THY1/BRSK1/IGHMBP2/ITGA4/NOS1/CYTH2/KLC1/PENK | 16 | FALSE | FALSE |
| robust_up | CC | GO:0005680 | anaphase-promoting complex | 1/1304 | 18/11342 | 0.889216780889513 | 0.999999588263341 | 0.999646356335308 | CDC23 | 1 | FALSE | FALSE |
| robust_up | CC | GO:0016460 | myosin II complex | 1/1304 | 18/11342 | 0.889216780889513 | 0.999999588263341 | 0.999646356335308 | LIMCH1 | 1 | FALSE | FALSE |
| robust_up | CC | GO:0034719 | SMN-Sm protein complex | 1/1304 | 18/11342 | 0.889216780889513 | 0.999999588263341 | 0.999646356335308 | SMN1 | 1 | FALSE | FALSE |
| robust_up | CC | GO:0048787 | presynaptic active zone membrane | 1/1304 | 18/11342 | 0.889216780889513 | 0.999999588263341 | 0.999646356335308 | CACNA2D2 | 1 | FALSE | FALSE |
| robust_up | CC | GO:0098845 | postsynaptic endosome | 1/1304 | 18/11342 | 0.889216780889513 | 0.999999588263341 | 0.999646356335308 | ANP32E | 1 | FALSE | FALSE |
| robust_up | CC | GO:0090575 | RNA polymerase II transcription regulator complex | 19/1304 | 209/11342 | 0.889812249987484 | 0.999999588263341 | 0.999646356335308 | MAFK/STAT4/MED11/TCF7/RFX5/MNAT1/GTF2E1/STAT | 19 | FALSE | FALSE |
| robust_up | CC | GO:0000794 | condensed nuclear chromosome | 3/1304 | 44/11342 | 0.895313203220489 | 0.999999588263341 | 0.999646356335308 | RPA1/RAD9A/UBE2I | 3 | FALSE | FALSE |
| robust_up | CC | GO:0043197 | dendritic spine | 10/1304 | 120/11342 | 0.896329737583549 | 0.999999588263341 | 0.999646356335308 | PRKAR2B/NOS1/P2RX6/SLC9A5/CLCN2/KCNA4/CAMK2A | 10 | FALSE | FALSE |
| robust_up | CC | GO:0055037 | recycling endosome | 15/1304 | 171/11342 | 0.897446132648277 | 0.999999588263341 | 0.999646356335308 | SCAMP5/SORL1/TBC1D17/RASSF9/VPS52/ACAP1/VIPAS | 15 | FALSE | FALSE |
| robust_up | CC | GO:0005840 | ribosome | 19/1304 | 211/11342 | 0.898548180900449 | 0.999999588263341 | 0.999646356335308 | ZCCHC17/RPS6KL1/MRPS21/RPS27L/MRPL46/MRPL10/ | 19 | FALSE | FALSE |
| robust_up | CC | GO:0030120 | vesicle coat | 4/1304 | 56/11342 | 0.898830535661449 | 0.999999588263341 | 0.999646356335308 | CLTCL1/KLHL12/COPZ2/PDCD6 | 4 | FALSE | FALSE |
| robust_up | CC | GO:0001650 | fibrillar center | 12/1304 | 141/11342 | 0.898916889774844 | 0.999999588263341 | 0.999646356335308 | ORC6/HERC4/TTC8/SNRPB2/RAE1/RSAD2/ARHGAP33/G[illegible] | 12 | FALSE | FALSE |
| robust_up | CC | GO:0044309 | neuron spine | 10/1304 | 121/11342 | 0.901779873197029 | 0.999999588263341 | 0.999646356335308 | PRKAR2B/NOS1/P2RX6/SLC9A5/CLCN2/KCNA4/CAMK2A | 10 | FALSE | FALSE |
| robust_up | CC | GO:0000178 | exosome (RNase complex) | 1/1304 | 19/11342 | 0.901973873588212 | 0.999999588263341 | 0.999646356335308 | C1D | 1 | FALSE | FALSE |
| robust_up | CC | GO:0005682 | U5 snRNP | 1/1304 | 19/11342 | 0.901973873588212 | 0.999999588263341 | 0.999646356335308 | SNRPN | 1 | FALSE | FALSE |
| robust_up | CC | GO:0005790 | smooth endoplasmic reticulum | 1/1304 | 19/11342 | 0.901973873588212 | 0.999999588263341 | 0.999646356335308 | NAPEPLD | 1 | FALSE | FALSE |
| robust_up | CC | GO:0042575 | DNA polymerase complex | 1/1304 | 19/11342 | 0.901973873588212 | 0.999999588263341 | 0.999646356335308 | POLG2 | 1 | FALSE | FALSE |
| robust_up | CC | GO:0016323 | basolateral plasma membrane | 14/1304 | 162/11342 | 0.902376815416439 | 0.999999588263341 | 0.999646356335308 | LIN7B/EPB41/SLC6A13/DLG2/CLCN2/SLC43A2/SLC30A1 | 14 | FALSE | FALSE |
| robust_up | CC | GO:0014704 | intercalated disc | 3/1304 | 45/11342 | 0.903815322143241 | 0.999999588263341 | 0.999646356335308 | PGM5/PAK1/FXYD1 | 3 | FALSE | FALSE |
| robust_up | CC | GO:0031248 | protein acetyltransferase complex | 7/1304 | 90/11342 | 0.90521541588729 | 0.999999588263341 | 0.999646356335308 | MEAF6/RUVBL1/NAA10/MBIP/TADA3/MBTD1/DMAP1 | 7 | FALSE | FALSE |
| robust_up | CC | GO:1904724 | tertiary granule lumen | 2/1304 | 33/11342 | 0.906396089322211 | 0.999999588263341 | 0.999646356335308 | QPCT/B2M | 2 | FALSE | FALSE |
| robust_up | CC | GO:0000421 | autophagosome membrane | 3/1304 | 46/11342 | 0.911688215201559 | 0.999999588263341 | 0.999646356335308 | GABARAPL2/RAB24/RAB2B | 3 | FALSE | FALSE |

| set | ONTOLOGY | ID | Description | GeneRatio | BgRatio | pvalue | p.adjust | qvalue | geneID | Count | contains_NPPA | contains_NPPB |
|---|---|---|---|---|---|---|---|---|---|---|---|---|
| robust_up | CC | GO:0008023 | transcription elongation factor complex | 3/1304 | 46/11342 | 0.911688215201559 | 0.999999588263341 | 0.999646356335308 | TTF2/TCEA2/AFF3 | 3 | FALSE | FALSE |
| robust_up | CC | GO:0005776 | autophagosome | 8/1304 | 102/11342 | 0.912460849564987 | 0.999999588263341 | 0.999646356335308 | TBC1D17/GABARAPL2/OSBPL7/RAB24/TP53INP1/PIP4K | 8 | FALSE | FALSE |
| robust_up | CC | GO:0000164 | protein phosphatase type 1 complex | 1/1304 | 20/11342 | 0.913262937338188 | 0.999999588263341 | 0.999646356335308 | PPP1R3C | 1 | FALSE | FALSE |
| robust_up | CC | GO:0005697 | telomerase holoenzyme complex | 1/1304 | 20/11342 | 0.913262937338188 | 0.999999588263341 | 0.999646356335308 | GAR1 | 1 | FALSE | FALSE |
| robust_up | CC | GO:0000123 | histone acetyltransferase complex | 6/1304 | 81/11342 | 0.916124610793543 | 0.999999588263341 | 0.999646356335308 | MEAF6/RUVBL1/MBIP/TADA3/MBTD1/DMAP1 | 6 | FALSE | FALSE |
| robust_up | CC | GO:0098687 | chromosomal region | 28/1304 | 304/11342 | 0.916173388517118 | 0.999999588263341 | 0.999646356335308 | ORC2/SKA2/NUP43/NUP37/MEAF6/DYNLL1/DCTN6/MA | 28 | FALSE | FALSE |
| robust_up | CC | GO:0070461 | SAGA-type complex | 2/1304 | 35/11342 | 0.92312364490996 | 0.999999588263341 | 0.999646356335308 | MBIP/TADA3 | 2 | FALSE | FALSE |
| robust_up | CC | GO:0030057 | desmosome | 1/1304 | 21/11342 | 0.923252791578693 | 0.999999588263341 | 0.999646356335308 | JAM3 | 1 | FALSE | FALSE |
| robust_up | CC | GO:0043073 | germ cell nucleus | 3/1304 | 48/11342 | 0.925701328051549 | 0.999999588263341 | 0.999646356335308 | RPA1/HMGN1/MAEL | 3 | FALSE | FALSE |
| robust_up | CC | GO:0030117 | membrane coat | 6/1304 | 83/11342 | 0.926791722029735 | 0.999999588263341 | 0.999646356335308 | CLTCL1/KLHL12/COPZ2/AP3M2/PDCD6/AP4B1 | 6 | FALSE | FALSE |
| robust_up | CC | GO:0048475 | coated membrane | 6/1304 | 83/11342 | 0.926791722029735 | 0.999999588263341 | 0.999646356335308 | CLTCL1/KLHL12/COPZ2/AP3M2/PDCD6/AP4B1 | 6 | FALSE | FALSE |
| robust_up | CC | GO:0030426 | growth cone | 10/1304 | 127/11342 | 0.929675534104777 | 0.999999588263341 | 0.999646356335308 | THY1/IGHMBP2/ITGA4/CYTH2/KLC1/FSCN1/TRAK1/CIB1 | 10 | FALSE | FALSE |
| robust_up | CC | GO:0022627 | cytosolic small ribosomal subunit | 2/1304 | 36/11342 | 0.930390008105294 | 0.999999588263341 | 0.999646356335308 | RPS27L/RPS26 | 2 | FALSE | FALSE |
| robust_up | CC | GO:0030119 | AP-type membrane coat adaptor complex | 2/1304 | 36/11342 | 0.930390008105294 | 0.999999588263341 | 0.999646356335308 | AP3M2/AP4B1 | 2 | FALSE | FALSE |
| robust_up | CC | GO:0031093 | platelet alpha granule lumen | 3/1304 | 49/11342 | 0.93191527564013 | 0.999999588263341 | 0.999646356335308 | CLU/MAGED2/VEGFC | 3 | FALSE | FALSE |
| robust_up | CC | GO:0070821 | tertiary granule membrane | 3/1304 | 49/11342 | 0.93191527564013 | 0.999999588263341 | 0.999646356335308 | DYNLL1/ADAM8/ITGAX | 3 | FALSE | FALSE |
| robust_up | CC | GO:0000124 | SAGA complex | 1/1304 | 22/11342 | 0.932092855158005 | 0.999999588263341 | 0.999646356335308 | TADA3 | 1 | FALSE | FALSE |
| robust_up | CC | GO:0001891 | phagocytic cup | 1/1304 | 22/11342 | 0.932092855158005 | 0.999999588263341 | 0.999646356335308 | BIN2 | 1 | FALSE | FALSE |
| robust_up | CC | GO:0005834 | heterotrimeric G-protein complex | 1/1304 | 22/11342 | 0.932092855158005 | 0.999999588263341 | 0.999646356335308 | GNA14 | 1 | FALSE | FALSE |
| robust_up | CC | GO:0044233 | mitochondria-associated endoplasmic reticulum membr[illegible] | 1/1304 | 22/11342 | 0.932092855158005 | 0.999999588263341 | 0.999646356335308 | MBOAT7 | 1 | FALSE | FALSE |
| robust_up | CC | GO:0044295 | axonal growth cone | 1/1304 | 22/11342 | 0.932092855158005 | 0.999999588263341 | 0.999646356335308 | TRAK1 | 1 | FALSE | FALSE |
| robust_up | CC | GO:0005775 | vacuolar lumen | 10/1304 | 128/11342 | 0.933592391818712 | 0.999999588263341 | 0.999646356335308 | CHID1/ADA2/SDC3/EPDR1/SGSH/NHLRC3/AGRN/LGMN | 10 | FALSE | FALSE |
| robust_up | CC | GO:0098984 | neuron to neuron synapse | 25/1304 | 282/11342 | 0.93713030889946 | 0.999999588263341 | 0.999646356335308 | ANP32E/DYNLL2/CAMK2B/GRM1/BRSK1/LIN7B/HOMER | 25 | FALSE | FALSE |
| robust_up | CC | GO:0044391 | ribosomal subunit | 14/1304 | 171/11342 | 0.9373495270629 | 0.999999588263341 | 0.999646356335308 | ZCCHC17/MRPS21/RPS27L/MRPL46/MRPL10/MRPS14/[illegible] | 14 | FALSE | FALSE |
| robust_up | CC | GO:0030665 | clathrin-coated vesicle membrane | 7/1304 | 97/11342 | 0.939666750089203 | 0.999999588263341 | 0.999646356335308 | TYRP1/CLTCL1/RASSF9/FZD2/CHRM2/AP4B1/CD74 | 7 | FALSE | FALSE |
| robust_up | CC | GO:0005767 | secondary lysosome | 1/1304 | 23/11342 | 0.939915374316482 | 0.999999588263341 | 0.999646356335308 | ADAM8 | 1 | FALSE | FALSE |
| robust_up | CC | GO:0043195 | terminal bouton | 1/1304 | 23/11342 | 0.939915374316482 | 0.999999588263341 | 0.999646356335308 | SNCA | 1 | FALSE | FALSE |
| robust_up | CC | GO:0008287 | protein serine/threonine phosphatase complex | 3/1304 | 51/11342 | 0.94293025259994 | 0.999999588263341 | 0.999646356335308 | PPP2R2A/PPP1R3C/PTPA | 3 | FALSE | FALSE |
| robust_up | CC | GO:1903293 | phosphatase complex | 3/1304 | 51/11342 | 0.94293025259994 | 0.999999588263341 | 0.999646356335308 | PPP2R2A/PPP1R3C/PTPA | 3 | FALSE | FALSE |
| robust_up | CC | GO:0030427 | site of polarized growth | 10/1304 | 131/11342 | 0.944231690516607 | 0.999999588263341 | 0.999646356335308 | THY1/IGHMBP2/ITGA4/CYTH2/KLC1/FSCN1/TRAK1/CIB1 | 10 | FALSE | FALSE |
| robust_up | CC | GO:0016363 | nuclear matrix | 8/1304 | 110/11342 | 0.946796699134059 | 0.999999588263341 | 0.999646356335308 | ATXN1/IFFO1/RUVBL1/HLTF/MEN1/SMARCE1/BRD7/PA[illegible] | 8 | FALSE | FALSE |
| robust_up | CC | GO:0070971 | endoplasmic reticulum exit site | 1/1304 | 24/11342 | 0.946837394980084 | 0.999999588263341 | 0.999646356335308 | PDCD6 | 1 | FALSE | FALSE |
| robust_up | CC | GO:1905354 | exoribonuclease complex | 1/1304 | 24/11342 | 0.946837394980084 | 0.999999588263341 | 0.999646356335308 | C1D | 1 | FALSE | FALSE |
| robust_up | CC | GO:0030672 | synaptic vesicle membrane | 6/1304 | 88/11342 | 0.948397951018323 | 0.999999588263341 | 0.999646356335308 | SCAMP5/ANP32E/BSN/STX16/SNCA/BIN1 | 6 | FALSE | FALSE |
| robust_up | CC | GO:0099501 | exocytic vesicle membrane | 6/1304 | 88/11342 | 0.948397951018323 | 0.999999588263341 | 0.999646356335308 | SCAMP5/ANP32E/BSN/STX16/SNCA/BIN1 | 6 | FALSE | FALSE |
| robust_up | CC | GO:0000152 | nuclear ubiquitin ligase complex | 2/1304 | 39/11342 | 0.9484827127888 | 0.999999588263341 | 0.999646356335308 | CBX8/CDC23 | 2 | FALSE | FALSE |
| robust_up | CC | GO:0001673 | male germ cell nucleus | 2/1304 | 39/11342 | 0.9484827127888 | 0.999999588263341 | 0.999646356335308 | RPA1/MAEL | 2 | FALSE | FALSE |
| robust_up | CC | GO:0030133 | transport vesicle | 28/1304 | 317/11342 | 0.949148883822207 | 0.999999588263341 | 0.999646356335308 | SCAMP5/ANP32E/CLTCL1/SORL1/BRSK1/KLHL12/MAP6/ | 28 | FALSE | FALSE |
| robust_up | CC | GO:0030662 | coated vesicle membrane | 12/1304 | 154/11342 | 0.949247829872963 | 0.999999588263341 | 0.999646356335308 | TYRP1/CLTCL1/KLHL12/COPZ2/RASSF9/PDCD6/B2M/FZ | 12 | FALSE | FALSE |
| robust_up | CC | GO:0044291 | cell-cell contact zone | 4/1304 | 65/11342 | 0.950420687995707 | 0.999999588263341 | 0.999646356335308 | JAM3/PGM5/PAK1/FXYD1 | 4 | FALSE | FALSE |
| robust_up | CC | GO:0036464 | cytoplasmic ribonucleoprotein granule | 17/1304 | 207/11342 | 0.951239067964436 | 0.999999588263341 | 0.999646356335308 | POLI/SNRPB2/AGO4/ANKRD34C/AGO1/CNOT3/LSM4/S[illegible] | 17 | FALSE | FALSE |
| robust_up | CC | GO:0005938 | cell cortex | 20/1304 | 238/11342 | 0.951877032094427 | 0.999999588263341 | 0.999646356335308 | EPB41/CIB2/BIN2/FMNL1/FGF1/ASTN2/PARD6G/PHLDB | 20 | FALSE | FALSE |
| robust_up | CC | GO:0140168 | nuclear ribonucleoprotein granule | 38/1304 | 417/11342 | 0.952424655534297 | 0.999999588263341 | 0.999646356335308 | VRK1/NUP43/PABPN1/POLI/PPIE/SNRPB2/PIP5K1A/SU | 38 | FALSE | FALSE |
| robust_up | CC | GO:0005640 | nuclear outer membrane | 1/1304 | 25/11342 | 0.95296250868798 | 0.999999588263341 | 0.999646356335308 | SNCA | 1 | FALSE | FALSE |
| robust_up | CC | GO:0032045 | guanyl-nucleotide exchange factor complex | 1/1304 | 25/11342 | 0.95296250868798 | 0.999999588263341 | 0.999646356335308 | LAMTOR4 | 1 | FALSE | FALSE |
| robust_up | CC | GO:0097225 | sperm midpiece | 1/1304 | 25/11342 | 0.95296250868798 | 0.999999588263341 | 0.999646356335308 | SLC26A6 | 1 | FALSE | FALSE |
| robust_up | CC | GO:0098858 | actin-based cell projection | 11/1304 | 146/11342 | 0.956496966485156 | 0.999999588263341 | 0.999646356335308 | JAM3/MYO1F/SPN/BBS2/HOMER2/CIB2/MORN4/FSCN1 | 11 | FALSE | FALSE |
| robust_up | CC | GO:0000792 | heterochromatin | 4/1304 | 67/11342 | 0.95795699496108 | 0.999999588263341 | 0.999646356335308 | ORC2/CBX8/IKZF1/KMT5C | 4 | FALSE | FALSE |
| robust_up | CC | GO:0032839 | dendrite cytoplasm | 1/1304 | 26/11342 | 0.958382398117234 | 0.999999588263341 | 0.999646356335308 | SOD1 | 1 | FALSE | FALSE |
| robust_up | CC | GO:0036452 | ESCRT complex | 1/1304 | 26/11342 | 0.958382398117234 | 0.999999588263341 | 0.999646356335308 | UBAP1L | 1 | FALSE | FALSE |
| robust_up | CC | GO:0031985 | Golgi cisterna | 5/1304 | 80/11342 | 0.960798626424927 | 0.999999588263341 | 0.999646356335308 | SORL1/NAGPA/NECAB3/GAL3ST3/STX16 | 5 | FALSE | FALSE |
| robust_up | CC | GO:0015935 | small ribosomal subunit | 4/1304 | 68/11342 | 0.961314439694424 | 0.999999588263341 | 0.999646356335308 | MRPS21/RPS27L/MRPS14/RPS26 | 4 | FALSE | FALSE |
| robust_up | CC | GO:0016514 | SWI/SNF complex | 1/1304 | 27/11342 | 0.963178205191742 | 0.999999588263341 | 0.999646356335308 | SMARCE1 | 1 | FALSE | FALSE |
| robust_up | CC | GO:0031091 | platelet alpha granule | 4/1304 | 69/11342 | 0.96442182968144 | 0.999999588263341 | 0.999646356335308 | CLU/MAGED2/VEGFC/SNCA | 4 | FALSE | FALSE |
| robust_up | CC | GO:0070382 | exocytic vesicle | 12/1304 | 161/11342 | 0.965947881352116 | 0.999999588263341 | 0.999646356335308 | SCAMP5/ANP32E/BRSK1/AP3M2/MME/COPS4/PENK/BS | 12 | FALSE | FALSE |
| robust_up | CC | GO:0032279 | asymmetric synapse | 21/1304 | 256/11342 | 0.966544089907208 | 0.999999588263341 | 0.999646356335308 | ANP32E/DYNLL2/CAMK2B/GRM1/BRSK1/LIN7B/HOMER | 21 | FALSE | FALSE |
| robust_up | CC | GO:0014069 | postsynaptic density | 20/1304 | 246/11342 | 0.967036331214633 | 0.999999588263341 | 0.999646356335308 | ANP32E/DYNLL2/CAMK2B/GRM1/BRSK1/LIN7B/HOMER | 20 | FALSE | FALSE |
| robust_up | CC | GO:1905360 | GTPase complex | 1/1304 | 28/11342 | 0.967421742127665 | 0.999999588263341 | 0.999646356335308 | GNA14 | 1 | FALSE | FALSE |
| robust_up | CC | GO:0008021 | synaptic vesicle | 11/1304 | 151/11342 | 0.967698728275938 | 0.999999588263341 | 0.999646356335308 | SCAMP5/ANP32E/BRSK1/AP3M2/MME/COPS4/PENK/BS | 11 | FALSE | FALSE |
| robust_up | CC | GO:0000781 | chromosome, telomeric region | 9/1304 | 129/11342 | 0.968006615791479 | 0.999999588263341 | 0.999646356335308 | ORC2/RPA1/HMBOX1/ORC3/MSH2/MEN1/GAR1/SLX4/ | 9 | FALSE | FALSE |
| robust_up | CC | GO:0030125 | clathrin vesicle coat | 1/1304 | 29/11342 | 0.971176563434499 | 0.999999588263341 | 0.999646356335308 | CLTCL1 | 1 | FALSE | FALSE |
| robust_up | CC | GO:0016605 | PML body | 6/1304 | 96/11342 | 0.971278522370514 | 0.999999588263341 | 0.999646356335308 | SPN/SUMO1/RPA1/HMBOX1/TP53INP1/UBE2I | 6 | FALSE | FALSE |

| set | ONTOLOGY | ID | Description | GeneRatio | BgRatio | pvalue | p.adjust | qvalue | geneID | Count | contains_NPPA | contains_NPPB |
|---|---|---|---|---|---|---|---|---|---|---|---|---|
| robust_up | CC | GO:0072562 | blood microparticle | 3/1304 | 59/11342 | 0.972424095065573 | 0.999999588263341 | 0.999646356335308 | APOA1/CIB2/CLU | 3 | FALSE | FALSE |
| robust_up | CC | GO:0031253 | cell projection membrane | 18/1304 | 230/11342 | 0.974154215770158 | 0.999999588263341 | 0.999646356335308 | THY1/PEX19/BBS2/TTC8/PIP5K1A/TMEM231/SLC9A5/C | 18 | FALSE | FALSE |
| robust_up | CC | GO:0005795 | Golgi stack | 7/1304 | 110/11342 | 0.975551418411577 | 0.999999588263341 | 0.999646356335308 | VRK1/SORL1/NAGPA/NECAB3/GAL3ST3/STX16/NSFL1C | 7 | FALSE | FALSE |
| robust_up | CC | GO:0015629 | actin cytoskeleton | 36/1304 | 415/11342 | 0.975706826722059 | 0.999999588263341 | 0.999646356335308 | JAM3/PDLIM2/MYO1F/DYNLL2/MYL2/STK38L/TNNI3/TN | 36 | FALSE | FALSE |
| robust_up | CC | GO:0099572 | postsynaptic specialization | 21/1304 | 263/11342 | 0.976162233112377 | 0.999999588263341 | 0.999646356335308 | ANP32E/DYNLL2/CAMK2B/GRM1/BRSK1/LIN7B/HOMER | 21 | FALSE | FALSE |
| robust_up | CC | GO:0019898 | extrinsic component of membrane | 7/1304 | 111/11342 | 0.977263342919983 | 0.999999588263341 | 0.999646356335308 | EMC2/GNA14/CDH24/SARM1/GFRA3/BIN1/COQ4 | 7 | FALSE | FALSE |
| robust_up | CC | GO:0005912 | adherens junction | 11/1304 | 157/11342 | 0.977681758231356 | 0.999999588263341 | 0.999646356335308 | PDLIM2/CCDC85B/LIN7B/NPHP1/DLG2/PGM5/FRMD5/C | 11 | FALSE | FALSE |
| robust_up | CC | GO:0000151 | ubiquitin ligase complex | 24/1304 | 296/11342 | 0.978257809119946 | 0.999999588263341 | 0.999646356335308 | CBX8/ZSWIM5/KLHL12/KLHL13/CRBN/MED11/KLHL6/F | 24 | FALSE | FALSE |
| robust_up | CC | GO:0016607 | nuclear speck | 31/1304 | 368/11342 | 0.978741656088777 | 0.999999588263341 | 0.999646356335308 | NUP43/PABPN1/POLI/PPIE/SNRPB2/PIP5K1A/SUMO1/T[illegible] | 31 | FALSE | FALSE |
| robust_up | CC | GO:0000922 | spindle pole | 10/1304 | 147/11342 | 0.979365468322696 | 0.999999588263341 | 0.999646356335308 | UNC119/BEX4/KATNAL2/MAD2L1/SPOUT1/CEP19/RAE1 | 10 | FALSE | FALSE |
| robust_up | CC | GO:0031234 | extrinsic component of cytoplasmic side of plasma mem | 1/1304 | 32/11342 | 0.980039589921079 | 0.999999588263341 | 0.999646356335308 | GNA14 | 1 | FALSE | FALSE |
| robust_up | CC | GO:0009898 | cytoplasmic side of plasma membrane | 7/1304 | 113/11342 | 0.980360112910473 | 0.999999588263341 | 0.999646356335308 | RGS2/PTPRC/GNA14/PGM5/MYZAP/TRAF2/KIT | 7 | FALSE | FALSE |
| robust_up | CC | GO:0005911 | cell-cell junction | 31/1304 | 370/11342 | 0.980507298301684 | 0.999999588263341 | 0.999646356335308 | JAM3/PDLIM2/JAML/CCND1/GJA3/CCDC85B/LIN7B/HPN | 31 | FALSE | FALSE |
| robust_up | CC | GO:0097431 | mitotic spindle pole | 1/1304 | 33/11342 | 0.982340949314794 | 0.999999588263341 | 0.999646356335308 | RAE1 | 1 | FALSE | FALSE |
| robust_up | CC | GO:0005884 | actin filament | 5/1304 | 90/11342 | 0.982389582562765 | 0.999999588263341 | 0.999646356335308 | JAM3/PDLIM2/GAS2/PAK1/SPECC1L | 5 | FALSE | FALSE |
| robust_up | CC | GO:0033116 | endoplasmic reticulum-Golgi intermediate compartme | 3/1304 | 64/11342 | 0.98275827032064 | 0.999999588263341 | 0.999646356335308 | COPZ2/COL7A1/AZIN2 | 3 | FALSE | FALSE |
| robust_up | CC | GO:0031902 | late endosome membrane | 9/1304 | 140/11342 | 0.984710967448455 | 0.999999588263341 | 0.999646356335308 | GIMAP5/SORL1/TMEM9/B2M/WDR91/STOML1/HLA-DM | 9 | FALSE | FALSE |
| robust_up | CC | GO:0005770 | late endosome | 19/1304 | 251/11342 | 0.985066183241133 | 0.999999588263341 | 0.999646356335308 | GIMAP5/CLTCL1/SORL1/VIPAS39/TMEM9/WDR48/VPS | 19 | FALSE | FALSE |
| robust_up | CC | GO:0005905 | clathrin-coated pit | 3/1304 | 66/11342 | 0.985751138611557 | 0.999999588263341 | 0.999646356335308 | CLTCL1/ATAT1/TNK2 | 3 | FALSE | FALSE |
| robust_up | CC | GO:0019897 | extrinsic component of plasma membrane | 3/1304 | 66/11342 | 0.985751138611557 | 0.999999588263341 | 0.999646356335308 | GNA14/CDH24/SARM1 | 3 | FALSE | FALSE |
| robust_up | CC | GO:0031901 | early endosome membrane | 10/1304 | 153/11342 | 0.986137320482921 | 0.999999588263341 | 0.999646356335308 | SORL1/PMEPA1/WASH6P/NAPEPLD/B2M/WDR91/WLS/ | 10 | FALSE | FALSE |
| robust_up | CC | GO:0097060 | synaptic membrane | 18/1304 | 242/11342 | 0.986401574312562 | 0.999999588263341 | 0.999646356335308 | ANP32E/GRM1/LIN7B/P2RX6/CACNA2D2/DLG2/SLC9A5 | 18 | FALSE | FALSE |
| robust_up | CC | GO:0022625 | cytosolic large ribosomal subunit | 2/1304 | 52/11342 | 0.986612730866804 | 0.999999588263341 | 0.999646356335308 | ZCCHC17/RPL35A | 2 | FALSE | FALSE |
| robust_up | CC | GO:0030135 | coated vesicle | 18/1304 | 245/11342 | 0.988489757367172 | 0.999999588263341 | 0.999646356335308 | TYRP1/CLTCL1/LMAN2L/TMED4/KLHL12/COPZ2/RASSF9 | 18 | FALSE | FALSE |
| robust_up | CC | GO:0010494 | cytoplasmic stress granule | 4/1304 | 82/11342 | 0.988504829112252 | 0.999999588263341 | 0.999646356335308 | DDX19A/PABPC1L/PARP12/RBFOX1 | 4 | FALSE | FALSE |
| robust_up | CC | GO:0030667 | secretory granule membrane | 15/1304 | 215/11342 | 0.99026459014549 | 0.999999588263341 | 0.999646356335308 | SELL/CADPS/ANXA7/DYNLL1/MME/ADAM8/PTPRC/ITGA | 15 | FALSE | FALSE |
| robust_up | CC | GO:0005793 | endoplasmic reticulum-Golgi intermediate compartment | 6/1304 | 110/11342 | 0.990365236653807 | 0.999999588263341 | 0.999646356335308 | LMAN2L/TMED4/TRAPPC2/COPZ2/COL7A1/AZIN2 | 6 | FALSE | FALSE |
| robust_up | CC | GO:0032587 | ruffle membrane | 4/1304 | 85/11342 | 0.991227778238034 | 0.999999588263341 | 0.999646356335308 | PIP5K1A/PAK1/CIB1/ARHGEF2 | 4 | FALSE | FALSE |
| robust_up | CC | GO:0031256 | leading edge membrane | 8/1304 | 136/11342 | 0.991307614479946 | 0.999999588263341 | 0.999646356335308 | THY1/PIP5K1A/SLC9A5/CLCN2/PAK1/GABRE/CIB1/ARHG | 8 | FALSE | FALSE |
| robust_up | CC | GO:1904813 | ficolin-1-rich granule lumen | 6/1304 | 112/11342 | 0.991807302418758 | 0.999999588263341 | 0.999646356335308 | COMMD3/PPIE/QPCT/PFKL/BIN2/PSMA2 | 6 | FALSE | FALSE |
| robust_up | CC | GO:0030863 | cortical cytoskeleton | 4/1304 | 86/11342 | 0.991989380174698 | 0.999999588263341 | 0.999646356335308 | EPB41/CIB2/MYZAP/BSN | 4 | FALSE | FALSE |
| robust_up | CC | GO:0098978 | glutamatergic synapse | 34/1304 | 423/11342 | 0.992852549886954 | 0.999999588263341 | 0.999646356335308 | NCDN/ANP32E/CADPS/DYNLL2/GRM1/THY1/EFR3A/AP3 | 34 | FALSE | FALSE |
| robust_up | CC | GO:0030666 | endocytic vesicle membrane | 9/1304 | 151/11342 | 0.993003582007631 | 0.999999588263341 | 0.999646356335308 | TYRP1/CAMK2B/B2M/WLS/CAMK2A/FZD2/CHRM2/HLA- | 9 | FALSE | FALSE |
| robust_up | CC | GO:0098793 | presynapse | 33/1304 | 414/11342 | 0.993287277095154 | 0.999999588263341 | 0.999646356335308 | SCAMP5/ANP32E/CADPS/THY1/BRSK1/SNPH/LIN7B/EF | 33 | FALSE | FALSE |
| robust_up | CC | GO:0101002 | ficolin-1-rich granule | 9/1304 | 152/11342 | 0.993496339376286 | 0.999999588263341 | 0.999646356335308 | DYNLL1/COMMD3/PPIE/ADAM8/QPCT/PFKL/ITGAX/BIN | 9 | FALSE | FALSE |
| robust_up | CC | GO:0030864 | cortical actin cytoskeleton | 2/1304 | 60/11342 | 0.994310282408926 | 0.999999588263341 | 0.999646356335308 | CIB2/MYZAP | 2 | FALSE | FALSE |
| robust_up | CC | GO:0034774 | secretory granule lumen | 16/1304 | 235/11342 | 0.994319380825809 | 0.999999588263341 | 0.999646356335308 | APOA1/SERPINI1/PPIE/QPCT/PFKL/BIN2/B2M/CLU/A | 16 | FALSE | FALSE |
| robust_up | CC | GO:0032580 | Golgi cisterna membrane | 2/1304 | 61/11342 | 0.99489307730846 | 0.999999588263341 | 0.999646356335308 | NAGPA/GAL3ST3 | 2 | FALSE | FALSE |
| robust_up | CC | GO:0060205 | cytoplasmic vesicle lumen | 16/1304 | 237/11342 | 0.994978999841847 | 0.999999588263341 | 0.999646356335308 | APOA1/SERPINI1/PPIE/QPCT/PFKL/BIN2/B2M/CLU/A | 16 | FALSE | FALSE |
| robust_up | CC | GO:0031983 | vesicle lumen | 16/1304 | 238/11342 | 0.995281295031265 | 0.999999588263341 | 0.999646356335308 | APOA1/SERPINI1/PPIE/QPCT/PFKL/BIN2/B2M/CLU/A | 16 | FALSE | FALSE |
| robust_up | CC | GO:0035577 | azurophil granule membrane | 1/1304 | 44/11342 | 0.995414215269278 | 0.999999588263341 | 0.999646356335308 | NDUFC2 | 1 | FALSE | FALSE |
| robust_up | CC | GO:0042581 | specific granule | 5/1304 | 106/11342 | 0.995495149324131 | 0.999999588263341 | 0.999646356335308 | ADAM8/QPCT/B2M/ACAA1/SLC44A2 | 5 | FALSE | FALSE |
| robust_up | CC | GO:0030175 | filopodium | 3/1304 | 78/11342 | 0.995589738163786 | 0.999999588263341 | 0.999646356335308 | MORN4/FSCN1/CIB1 | 3 | FALSE | FALSE |
| robust_up | CC | GO:0022626 | cytosolic ribosome | 5/1304 | 107/11342 | 0.995875029616923 | 0.999999588263341 | 0.999646356335308 | ZCCHC17/RPS27L/RPS26/RPL35A/RNF25 | 5 | FALSE | FALSE |
| robust_up | CC | GO:0070820 | tertiary granule | 5/1304 | 108/11342 | 0.99622403475693 | 0.999999588263341 | 0.999646356335308 | DYNLL1/ADAM8/QPCT/ITGAX/B2M | 5 | FALSE | FALSE |
| robust_up | CC | GO:0005901 | caveola | 2/1304 | 64/11342 | 0.996311981241577 | 0.999999588263341 | 0.999646356335308 | NOS1/FXYD1 | 2 | FALSE | FALSE |
| robust_up | CC | GO:0035578 | azurophil granule lumen | 2/1304 | 64/11342 | 0.996311981241577 | 0.999999588263341 | 0.999646356335308 | ADA2/NHLRC3 | 2 | FALSE | FALSE |
| robust_up | CC | GO:0045177 | apical part of cell | 21/1304 | 299/11342 | 0.996567898554901 | 0.999999588263341 | 0.999646356335308 | NPPA/SLC25A27/THY1/PEX19/HPN/MME/HOMER2/RAP | 21 | TRUE | FALSE |
| robust_up | CC | GO:0030136 | clathrin-coated vesicle | 9/1304 | 161/11342 | 0.996675153888956 | 0.999999588263341 | 0.999646356335308 | TYRP1/CLTCL1/RASSF9/FZD2/ASTN2/CHRM2/AP4B1/TN | 9 | FALSE | FALSE |
| robust_up | CC | GO:0030670 | phagocytic vesicle membrane | 2/1304 | 66/11342 | 0.997034504243858 | 0.999999588263341 | 0.999646356335308 | B2M/HLA-B | 2 | FALSE | FALSE |
| robust_up | CC | GO:0035579 | specific granule membrane | 2/1304 | 66/11342 | 0.997034504243858 | 0.999999588263341 | 0.999646356335308 | ADAM8/SLC44A2 | 2 | FALSE | FALSE |
| robust_up | CC | GO:0016324 | apical plasma membrane | 14/1304 | 224/11342 | 0.997351037558013 | 0.999999588263341 | 0.999646356335308 | THY1/PEX19/HPN/RAPGEF6/PARD6G/ABCG2/SLC22A4/F | 14 | FALSE | FALSE |
| robust_up | CC | GO:0042734 | presynaptic membrane | 4/1304 | 98/11342 | 0.997372818238376 | 0.999999588263341 | 0.999646356335308 | CACNA2D2/NAPEPLD/KCNJ3/PCDH17 | 4 | FALSE | FALSE |
| robust_up | CC | GO:0030139 | endocytic vesicle | 17/1304 | 261/11342 | 0.997735167692873 | 0.999999588263341 | 0.999646356335308 | TYRP1/CLTCL1/APOA1/CAMK2B/ADAM8/RAPGEF6/B2M | 17 | FALSE | FALSE |
| robust_up | CC | GO:0045335 | phagocytic vesicle | 5/1304 | 119/11342 | 0.998598871850338 | 0.999999588263341 | 0.999646356335308 | ADAM8/B2M/FMNL1/HLA-B/NOD1 | 5 | FALSE | FALSE |
| robust_up | CC | GO:0030496 | midbody | 8/1304 | 165/11342 | 0.999118370076041 | 0.999999588263341 | 0.999646356335308 | KIF13A/EML4/ANKRD54/MAPRE3/AGBL5/PIN1/CPEB3/D | 8 | FALSE | FALSE |
| robust_up | CC | GO:0030027 | lamellipodium | 9/1304 | 178/11342 | 0.99911919410376 | 0.999999588263341 | 0.999646356335308 | PIP5K1A/FGD1/EVL/CORO6/PAK1/FSCN1/CASP8/FGD3/C | 9 | FALSE | FALSE |
| robust_up | CC | GO:0045121 | membrane raft | 11/1304 | 206/11342 | 0.999283666834511 | 0.999999588263341 | 0.999646356335308 | THY1/MME/INPP5D/NOS1/UNC5B/PTPRC/ABCG2/STOM | 11 | FALSE | FALSE |
| robust_up | CC | GO:0042470 | melanosome | 3/1304 | 97/11342 | 0.999363853811609 | 0.999999588263341 | 0.999646356335308 | TYRP1/SYTL2/HPS4 | 3 | FALSE | FALSE |
| robust_up | CC | GO:0048770 | pigment granule | 3/1304 | 97/11342 | 0.999363853811609 | 0.999999588263341 | 0.999646356335308 | TYRP1/SYTL2/HPS4 | 3 | FALSE | FALSE |
| robust_up | CC | GO:0098857 | membrane microdomain | 11/1304 | 208/11342 | 0.999385710185153 | 0.999999588263341 | 0.999646356335308 | THY1/MME/INPP5D/NOS1/UNC5B/PTPRC/ABCG2/STOM | 11 | FALSE | FALSE |
| robust_up | CC | GO:0044853 | plasma membrane raft | 2/1304 | 82/11342 | 0.999494704893713 | 0.999999588263341 | 0.999646356335308 | NOS1/FXYD1 | 2 | FALSE | FALSE |

| set | ONTOLOGY | ID | Description | GeneRatio | BgRatio | pvalue | p.adjust | qvalue | geneID | Count | contains_NPPA | contains_NPPB |
|---|---|---|---|---|---|---|---|---|---|---|---|---|
| robust_up | CC | GO:0001726 | ruffle | 7/1304 | 162/11342 | 0.999638941481364 | 0.999999588263341 | 0.999646356335308 | PIP5K1A/FGD1/PAK1/FSCN1/FGD3/CIB1/ARHGEF2 | 7 | FALSE | FALSE |
| robust_up | CC | GO:0030055 | cell-substrate junction | 26/1304 | 399/11342 | 0.999757483980999 | 0.999999588263341 | 0.999646356335308 | TSPAN9/HSPB1/PCBP2/THY1/MME/PIP5K1A/ATAT1/ITG | 26 | FALSE | FALSE |
| robust_up | CC | GO:0005925 | focal adhesion | 25/1304 | 391/11342 | 0.999803967744672 | 0.999999588263341 | 0.999646356335308 | TSPAN9/HSPB1/PCBP2/THY1/MME/PIP5K1A/ATAT1/ITG | 25 | FALSE | FALSE |
| robust_up | CC | GO:0005766 | primary lysosome | 3/1304 | 113/11342 | 0.999882162341231 | 0.999999588263341 | 0.999646356335308 | ADA2/NDUFC2/NHLRC3 | 3 | FALSE | FALSE |
| robust_up | CC | GO:0042582 | azurophil granule | 3/1304 | 113/11342 | 0.999882162341231 | 0.999999588263341 | 0.999646356335308 | ADA2/NDUFC2/NHLRC3 | 3 | FALSE | FALSE |
| robust_up | CC | GO:0005774 | vacuolar membrane | 25/1304 | 400/11342 | 0.999889923543548 | 0.999999588263341 | 0.999646356335308 | GIMAP5/GFAP/GABARAPL2/ATRAID/TMEM9/BORCS7/B | 25 | FALSE | FALSE |
| robust_up | CC | GO:0005769 | early endosome | 20/1304 | 345/11342 | 0.999914342754665 | 0.999999588263341 | 0.999646356335308 | SORL1/APOA1/ARRDC3/AP3M2/MME/VIPAS39/PMEPA1 | 20 | FALSE | FALSE |
| robust_up | CC | GO:0010008 | endosome membrane | 29/1304 | 463/11342 | 0.999963009246299 | 0.999999588263341 | 0.999646356335308 | SCAMP5/KIF13A/NCDN/GIMAP5/ANP32E/TYRP1/SORL1 | 29 | FALSE | FALSE |
| robust_up | CC | GO:0005765 | lysosomal membrane | 21/1304 | 370/11342 | 0.999965672464977 | 0.999999588263341 | 0.999646356335308 | GIMAP5/GFAP/ATRAID/TMEM9/BORCS7/B2M/SESN2/IT | 21 | FALSE | FALSE |
| robust_up | CC | GO:0098852 | lytic vacuole membrane | 21/1304 | 370/11342 | 0.999965672464977 | 0.999999588263341 | 0.999646356335308 | GIMAP5/GFAP/ATRAID/TMEM9/BORCS7/B2M/SESN2/IT | 21 | FALSE | FALSE |
| robust_up | CC | GO:0030684 | preribosome | 1/1304 | 98/11342 | 0.999994001371342 | 0.999999588263341 | 0.999646356335308 | NSA2 | 1 | FALSE | FALSE |
| robust_up | CC | GO:0031252 | cell leading edge | 15/1304 | 350/11342 | 0.999999588263341 | 0.999999588263341 | 0.999646356335308 | THY1/PIP5K1A/FGD1/SLC9A5/EVL/CLCN2/CORO6/PAK1 | 15 | FALSE | FALSE |

| outcome | gcst | gene | method | n_iv | beta | se | p | OR | OR_95CI | Q | Q_df | Q_p | egger_intercept | egger_intercept_p | I2_GX | mean_F | min_F | FDR |
|---|---|---|---|---|---|---|---|---|---|---|---|---|---|---|---|---|---|---|
| HFpEFmeta | GCST90274764 | CCL11 | Egger | 3 | 1.2563780690463 | 2.09986430732106 | 0.549630482641774 | 3.51267575017911 | 0.057-215.317 | 0.882833726545913 | 2 | 0.643124555678511 | -0.0941473668612952 | 0.567545074170473 | 98.0327263822551 | 40.5752354404604 | 37.8271242014812 | 0.841124735780646 |
| HFpEFmeta | GCST90274764 | CCL11 | IVW_FE | 3 | 0.0567248660209619 | 0.0755760245334167 | 0.452913319266502 | 1.05836457827572 | 0.913-1.227 | 0.882833726545913 | 2 | 0.643124555678511 | -0.0941473668612952 | 0.567545074170473 | 98.0327263822551 | 40.5752354404604 | 37.8271242014812 | 0.841124735780646 |
| HFpEFmeta | GCST90274764 | CCL11 | IVW_RE | 3 | 0.0567248660209619 | 0.0755760245334167 | 0.452913319266502 | 1.05836457827572 | 0.913-1.227 | 0.882833726545913 | 2 | 0.643124555678511 | -0.0941473668612952 | 0.567545074170473 | 98.0327263822551 | 40.5752354404604 | 37.8271242014812 | 0.841124735780646 |
| HFpEFmeta | GCST90274764 | CCL11 | Simple_mode | 3 | 0.019705585980551 | 0.113295942619438 | 0.861920318034863 | 1.01990102266058 | 0.817-1.273 | 0.882833726545913 | 2 | 0.643124555678511 | -0.0941473668612952 | 0.567545074170473 | 98.0327263822551 | 40.5752354404604 | 37.8271242014812 | 0.841124735780646 |
| HFpEFmeta | GCST90274764 | CCL11 | Weighted_median | 3 | 0.0432683335412211 | 0.092091062932619 | 0.638467250509159 | 1.04421805598939 | 0.872-1.251 | 0.882833726545913 | 2 | 0.643124555678511 | -0.0941473668612952 | 0.567545074170473 | 98.0327263822551 | 40.5752354404604 | 37.8271242014812 | 0.841124735780646 |
| HFpEFmeta | GCST90274764 | CCL11 | Weighted_mode | 3 | 0.019705585980551 | 0.111440956538041 | 0.859645577541024 | 1.01990102266058 | 0.820-1.269 | 0.882833726545913 | 2 | 0.643124555678511 | -0.0941473668612952 | 0.567545074170473 | 98.0327263822551 | 40.5752354404604 | 37.8271242014812 | 0.841124735780646 |
| HFpEFmeta | GCST90274824 | CCL13 | Egger | 4 | -0.0194677791893856 | 0.0757808893153242 | 0.797259345310499 | 0.980720494288901 | 0.845-1.138 | 0.44018465155355 | 3 | 0.931821723823392 | 0.0022236408566318 | 0.870941235435706 | 99.3666061798625 | 178.038920891456 | 81.5422579003901 | 0.871763295574686 |
| HFpEFmeta | GCST90274824 | CCL13 | IVW_FE | 4 | -0.0082093664832785 | 0.0306673818433312 | 0.788937570364546 | 0.991824238344758 | 0.934-1.053 | 0.44018465155355 | 3 | 0.931821723823392 | 0.0022236408566318 | 0.870941235435706 | 99.3666061798625 | 178.038920891456 | 81.5422579003901 | 0.871763295574686 |
| HFpEFmeta | GCST90274824 | CCL13 | IVW_RE | 4 | -0.0082093664832785 | 0.0306673818433312 | 0.788937570364546 | 0.991824238344758 | 0.934-1.053 | 0.44018465155355 | 3 | 0.931821723823392 | 0.0022236408566318 | 0.870941235435706 | 99.3666061798625 | 178.038920891456 | 81.5422579003901 | 0.871763295574686 |
| HFpEFmeta | GCST90274824 | CCL13 | Simple_mode | 4 | 0.0050124225958417 | 0.0454965451776225 | 0.912273364906362 | 1.00502500580131 | 0.919-1.099 | 0.44018465155355 | 3 | 0.931821723823392 | 0.0022236408566318 | 0.870941235435706 | 99.3666061798625 | 178.038920891456 | 81.5422579003901 | 0.871763295574686 |
| HFpEFmeta | GCST90274824 | CCL13 | Weighted_median | 4 | -0.0049536747337331 | 0.0351308656982936 | 0.887864935128833 | 0.9950585744784 | 0.929-1.066 | 0.44018465155355 | 3 | 0.931821723823392 | 0.0022236408566318 | 0.870941235435706 | 99.3666061798625 | 178.038920891456 | 81.5422579003901 | 0.871763295574686 |
| HFpEFmeta | GCST90274824 | CCL13 | Weighted_mode | 4 | -0.0211279924555076 | 0.0413602814765455 | 0.609471457129617 | 0.979093639950179 | 0.903-1.062 | 0.44018465155355 | 3 | 0.931821723823392 | 0.0022236408566318 | 0.870941235435706 | 99.3666061798625 | 178.038920891456 | 81.5422579003901 | 0.871763295574686 |
| HFpEFmeta | GCST90274765 | CCL19 | Egger | 3 | 0.024480928723813 | 0.0718178005349771 | 0.733197308958119 | 1.02478304700031 | 0.890-1.180 | 0.800341911988561 | 2 | 0.670205460600496 | -0.0058446257974144 | 0.780198878403813 | 99.6143469392923 | 181.950528382943 | 74.162491349481 | 0.871763295574686 |
| HFpEFmeta | GCST90274765 | CCL19 | IVW_FE | 3 | 0.0065511205599512 | 0.032087951155851 | 0.838227385831003 | 1.00657262608636 | 0.945-1.072 | 0.800341911988561 | 2 | 0.670205460600496 | -0.0058446257974144 | 0.780198878403813 | 99.6143469392923 | 181.950528382943 | 74.162491349481 | 0.871763295574686 |
| HFpEFmeta | GCST90274765 | CCL19 | IVW_RE | 3 | 0.0065511205599512 | 0.032087951155851 | 0.838227385831003 | 1.00657262608636 | 0.945-1.072 | 0.800341911988561 | 2 | 0.670205460600496 | -0.0058446257974144 | 0.780198878403813 | 99.6143469392923 | 181.950528382943 | 74.162491349481 | 0.871763295574686 |
| HFpEFmeta | GCST90274765 | CCL19 | Simple_mode | 3 | 0.0167410562724372 | 0.0432670883838852 | 0.698812791760409 | 1.0168819730218 | 0.934-1.107 | 0.800341911988561 | 2 | 0.670205460600496 | -0.0058446257974144 | 0.780198878403813 | 99.6143469392923 | 181.950528382943 | 74.162491349481 | 0.871763295574686 |
| HFpEFmeta | GCST90274765 | CCL19 | Weighted_median | 3 | 0.0105117336711884 | 0.0342868267673181 | 0.759161339770406 | 1.01056717603842 | 0.945-1.081 | 0.800341911988561 | 2 | 0.670205460600496 | -0.0058446257974144 | 0.780198878403813 | 99.6143469392923 | 181.950528382943 | 74.162491349481 | 0.871763295574686 |
| HFpEFmeta | GCST90274765 | CCL19 | Weighted_mode | 3 | 0.0113730577873099 | 0.0364287675011007 | 0.754888603586027 | 1.01143797688515 | 0.942-1.086 | 0.800341911988561 | 2 | 0.670205460600496 | -0.0058446257974144 | 0.780198878403813 | 99.6143469392923 | 181.950528382943 | 74.162491349481 | 0.871763295574686 |
| HFpEFmeta | GCST90274821 | CCL2 | Egger | 3 | -0.0011884656822309 | 0.0799702420928143 | 0.98814279549626 | 0.998812240263416 | 0.854-1.168 | 0.929667584098642 | 2 | 0.628239514914847 | -0.0041876238269143 | 0.7778879791523 | 97.7668361308266 | 168.886277333147 | 51.7432384718593 | 0.854903825670176 |
| HFpEFmeta | GCST90274821 | CCL2 | IVW_FE | 3 | -0.0215107409593359 | 0.034706912711895 | 0.535400918924688 | 0.978718965032086 | 0.914-1.048 | 0.929667584098642 | 2 | 0.628239514914847 | -0.0041876238269143 | 0.7778879791523 | 97.7668361308266 | 168.886277333147 | 51.7432384718593 | 0.854903825670176 |
| HFpEFmeta | GCST90274821 | CCL2 | IVW_RE | 3 | -0.0215107409593359 | 0.034706912711895 | 0.535400918924688 | 0.978718965032086 | 0.914-1.048 | 0.929667584098642 | 2 | 0.628239514914847 | -0.0041876238269143 | 0.7778879791523 | 97.7668361308266 | 168.886277333147 | 51.7432384718593 | 0.854903825670176 |
| HFpEFmeta | GCST90274821 | CCL2 | Simple_mode | 3 | -0.018511383492281 | 0.0466420350362011 | 0.691454488750099 | 0.981658899821679 | 0.896-1.076 | 0.929667584098642 | 2 | 0.628239514914847 | -0.0041876238269143 | 0.7778879791523 | 97.7668361308266 | 168.886277333147 | 51.7432384718593 | 0.854903825670176 |
| HFpEFmeta | GCST90274821 | CCL2 | Weighted_median | 3 | -0.0185038096501864 | 0.0372716285795984 | 0.619571095723458 | 0.981666334779332 | 0.913-1.056 | 0.929667584098642 | 2 | 0.628239514914847 | -0.0041876238269143 | 0.7778879791523 | 97.7668361308266 | 168.886277333147 | 51.7432384718593 | 0.854903825670176 |
| HFpEFmeta | GCST90274821 | CCL2 | Weighted_mode | 3 | -0.018511383492281 | 0.0406072722719106 | 0.648487956826527 | 0.981658899821679 | 0.907-1.063 | 0.929667584098642 | 2 | 0.628239514914847 | -0.0041876238269143 | 0.7778879791523 | 97.7668361308266 | 168.886277333147 | 51.7432384718593 | 0.854903825670176 |
| HFpEFmeta | GCST90274767 | CCL23 | Egger | 3 | 0.0026962935006655 | 0.0987886922380605 | 0.978225606236008 | 1.0026999317692 | 0.826-1.217 | 2.22288602251836 | 2 | 0.329083746736076 | 0.0026056753318632 | 0.950134120381404 | 97.8351637864728 | 383.69513350851 | 29.7904682622269 | 0.871763295574686 |
| HFpEFmeta | GCST90274767 | CCL23 | IVW_FE | 3 | 0.0085331020078313 | 0.0217597469197296 | 0.694946799640179 | 1.0085696126987 | 0.966-1.053 | 2.22288602251836 | 2 | 0.329083746736076 | 0.0026056753318632 | 0.950134120381404 | 97.8351637864728 | 383.69513350851 | 29.7904682622269 | 0.871763295574686 |
| HFpEFmeta | GCST90274767 | CCL23 | IVW_RE | 3 | 0.0085331020078313 | 0.022940212661319 | 0.709914176269938 | 1.0085696126987 | 0.964-1.055 | 2.22288602251836 | 2 | 0.329083746736076 | 0.0026056753318632 | 0.950134120381404 | 97.8351637864728 | 383.69513350851 | 29.7904682622269 | 0.871763295574686 |
| HFpEFmeta | GCST90274767 | CCL23 | Simple_mode | 3 | 0.0297093807194446 | 0.0383869218804338 | 0.438963093938472 | 1.03015510750987 | 0.955-1.111 | 2.22288602251836 | 2 | 0.329083746736076 | 0.0026056753318632 | 0.950134120381404 | 97.8351637864728 | 383.69513350851 | 29.7904682622269 | 0.871763295574686 |
| HFpEFmeta | GCST90274767 | CCL23 | Weighted_median | 3 | 0.0113360278070172 | 0.022587921736715 | 0.615764340792454 | 1.01140052405024 | 0.968-1.057 | 2.22288602251836 | 2 | 0.329083746736076 | 0.0026056753318632 | 0.950134120381404 | 97.8351637864728 | 383.69513350851 | 29.7904682622269 | 0.871763295574686 |
| HFpEFmeta | GCST90274767 | CCL23 | Weighted_mode | 3 | 0.0110395379226764 | 0.0227882059652532 | 0.628073031561905 | 1.01110069847566 | 0.967-1.057 | 2.22288602251836 | 2 | 0.329083746736076 | 0.0026056753318632 | 0.950134120381404 | 97.8351637864728 | 383.69513350851 | 29.7904682622269 | 0.871763295574686 |
| HFpEFmeta | GCST90274768 | CCL25 | Egger | 4 | -0.0020609587688551 | 0.0510771599272693 | 0.967814164308176 | 0.997941163548415 | 0.903-1.103 | 10.2795119531073 | 3 | 0.0163336717357083 | -0.0102251833150161 | 0.615392904752258 | 99.8952399433557 | 778.881661853397 | 61.9022234989946 | 0.841124735780646 |
| HFpEFmeta | GCST90274768 | CCL25 | IVW_FE | 4 | -0.0219118195985217 | 0.0151508400724143 | 0.148108627576116 | 0.978326500471283 | 0.950-1.008 | 10.2795119531073 | 3 | 0.0163336717357083 | -0.0102251833150161 | 0.615392904752258 | 99.8952399433557 | 778.881661853397 | 61.9022234989946 | 0.841124735780646 |
| HFpEFmeta | GCST90274768 | CCL25 | IVW_RE | 4 | -0.0219118195985217 | 0.0280454449433094 | 0.43462788447825 | 0.978326500471283 | 0.926-1.034 | 10.2795119531073 | 3 | 0.0163336717357083 | -0.0102251833150161 | 0.615392904752258 | 99.8952399433557 | 778.881661853397 | 61.9022234989946 | 0.841124735780646 |
| HFpEFmeta | GCST90274768 | CCL25 | Simple_mode | 4 | -0.0050492003465115 | 0.0479642388073753 | 0.916161485700919 | 0.994963525438203 | 0.906-1.093 | 10.2795119531073 | 3 | 0.0163336717357083 | -0.0102251833150161 | 0.615392904752258 | 99.8952399433557 | 778.881661853397 | 61.9022234989946 | 0.841124735780646 |
| HFpEFmeta | GCST90274768 | CCL25 | Weighted_median | 4 | -0.0176567890771003 | 0.0166282437345925 | 0.288301371185425 | 0.98249817860548 | 0.951-1.015 | 10.2795119531073 | 3 | 0.0163336717357083 | -0.0102251833150161 | 0.615392904752258 | 99.8952399433557 | 778.881661853397 | 61.9022234989946 | 0.841124735780646 |
| HFpEFmeta | GCST90274768 | CCL25 | Weighted_mode | 4 | -0.0102719192242947 | 0.0172358596874993 | 0.551200542445968 | 0.989780656765219 | 0.957-1.024 | 10.2795119531073 | 3 | 0.0163336717357083 | -0.0102251833150161 | 0.615392904752258 | 99.8952399433557 | 778.881661853397 | 61.9022234989946 | 0.841124735780646 |
| HFpEFmeta | GCST90274825 | CCL3 | Egger | 4 | 0.04989803291938 | 0.0436884656385575 | 0.253398791733857 | 1.05116390679638 | 0.965-1.145 | 0.686965006675166 | 3 | 0.876265544305812 | -0.0070303726312041 | 0.533405963667228 | 99.6281113845013 | 275.473087356253 | 29.7226886145405 | 0.694578003273233 |
| HFpEFmeta | GCST90274825 | CCL3 | IVW_FE | 4 | 0.0270950719929333 | 0.0238367471447399 | 0.255666499783553 | 1.02746548131115 | 0.981-1.077 | 0.686965006675166 | 3 | 0.876265544305812 | -0.0070303726312041 | 0.533405963667228 | 99.6281113845013 | 275.473087356253 | 29.7226886145405 | 0.694578003273233 |
| HFpEFmeta | GCST90274825 | CCL3 | IVW_RE | 4 | 0.0270950719929333 | 0.0238367471447399 | 0.255666499783553 | 1.02746548131115 | 0.981-1.077 | 0.686965006675166 | 3 | 0.876265544305812 | -0.0070303726312041 | 0.533405963667228 | 99.6281113845013 | 275.473087356253 | 29.7226886145405 | 0.694578003273233 |
| HFpEFmeta | GCST90274825 | CCL3 | Simple_mode | 4 | 0.0285895647554415 | 0.0387592631761413 | 0.460746071951098 | 1.02900216903502 | 0.954-1.110 | 0.686965006675166 | 3 | 0.876265544305812 | -0.0070303726312041 | 0.533405963667228 | 99.6281113845013 | 275.473087356253 | 29.7226886145405 | 0.694578003273233 |
| HFpEFmeta | GCST90274825 | CCL3 | Weighted_median | 4 | 0.0305404528642115 | 0.0247796545505706 | 0.217769468169053 | 1.03101159657732 | 0.982-1.082 | 0.686965006675166 | 3 | 0.876265544305812 | -0.0070303726312041 | 0.533405963667228 | 99.6281113845013 | 275.473087356253 | 29.7226886145405 | 0.694578003273233 |
| HFpEFmeta | GCST90274825 | CCL3 | Weighted_mode | 4 | 0.0310571687126508 | 0.0241129201767464 | 0.197749896734771 | 1.03154447427051 | 0.984-1.081 | 0.686965006675166 | 3 | 0.876265544305812 | -0.0070303726312041 | 0.533405963667228 | 99.6281113845013 | 275.473087356253 | 29.7226886145405 | 0.694578003273233 |
| HFpEFmeta | GCST90274823 | CCL7 | Egger | 3 | -0.588866898955883 | 1.64267790206448 | 0.719984257853271 | 0.55495574954945 | 0.022-13.885 | 0.741358302585154 | 2 | 0.690265376787207 | 0.0538985784969902 | 0.726230653741609 | 0 | 36.9605752131616 | 31.0852969632658 | 0.871763295574686 |
| HFpEFmeta | GCST90274823 | CCL7 | IVW_FE | 3 | -0.0142096927424883 | 0.0696031540820569 | 0.838233938052583 | 0.9858907884428 | 0.860-1.130 | 0.741358302585154 | 2 | 0.690265376787207 | 0.0538985784969902 | 0.726230653741609 | 0 | 36.9605752131616 | 31.0852969632658 | 0.871763295574686 |
| HFpEFmeta | GCST90274823 | CCL7 | IVW_RE | 3 | -0.0142096927424883 | 0.0696031540820569 | 0.838233938052583 | 0.9858907884428 | 0.860-1.130 | 0.741358302585154 | 2 | 0.690265376787207 | 0.0538985784969902 | 0.726230653741609 | 0 | 36.9605752131616 | 31.0852969632658 | 0.871763295574686 |
| HFpEFmeta | GCST90274823 | CCL7 | Simple_mode | 3 | -0.0495544523459195 | 0.0957557994124611 | 0.604801147781644 | 0.951653336968883 | 0.789-1.148 | 0.741358302585154 | 2 | 0.690265376787207 | 0.0538985784969902 | 0.726230653741609 | 0 | 36.9605752131616 | 31.0852969632658 | 0.871763295574686 |
| HFpEFmeta | GCST90274823 | CCL7 | Weighted_median | 3 | -0.0286513795545904 | 0.0838014151518627 | 0.73242906191756 | 0.971755179145126 | 0.825-1.145 | 0.741358302585154 | 2 | 0.690265376787207 | 0.0538985784969902 | 0.726230653741609 | 0 | 36.9605752131616 | 31.0852969632658 | 0.871763295574686 |
| HFpEFmeta | GCST90274823 | CCL7 | Weighted_mode | 3 | -0.0459885678178295 | 0.0969281153135344 | 0.635171516740713 | 0.955052880466817 | 0.790-1.155 | 0.741358302585154 | 2 | 0.690265376787207 | 0.0538985784969902 | 0.726230653741609 | 0 | 36.9605752131616 | 31.0852969632658 | 0.871763295574686 |
| HFpEFmeta | GCST90274771 | CD244 | Egger | 3 | -0.14589263051203 | 0.13539358456866 | 0.281237021804879 | 0.864250492336032 | 0.663-1.127 | 4.92330227602834 | 2 | 0.0852940024667758 | 0.0178829575384695 | 0.345565739598485 | 99.2908493267768 | 129.245009817383 | 31.2179390274628 | 0.854903825670176 |
| HFpEFmeta | GCST90274771 | CD244 | IVW_FE | 3 | -0.0333768175007619 | 0.0396777691477157 | 0.400237621452771 | 0.967174042809581 | 0.895-1.045 | 4.92330227602834 | 2 | 0.0852940024667758 | 0.0178829575384695 | 0.345565739598485 | 99.2908493267768 | 129.245009817383 | 31.2179390274628 | 0.854903825670176 |
| HFpEFmeta | GCST90274771 | CD244 | IVW_RE | 3 | -0.0333768175007619 | 0.0622530306509091 | 0.591856494694737 | 0.967174042809581 | 0.856-1.093 | 4.92330227602834 | 2 | 0.0852940024667758 | 0.0178829575384695 | 0.345565739598485 | 99.2908493267768 | 129.245009817383 | 31.2179390274628 | 0.854903825670176 |
| HFpEFmeta | GCST90274771 | CD244 | Simple_mode | 3 | -0.0566697640168084 | 0.0809668779630203 | 0.483981687952193 | 0.944906059830141 | 0.806-1.107 | 4.92330227602834 | 2 | 0.0852940024667758 | 0.0178829575384695 | 0.345565739598485 | 99.2908493267768 | 129.245009817383 | 31.2179390274628 | 0.854903825670176 |
| HFpEFmeta | GCST90274771 | CD244 | Weighted_median | 3 | -0.0612072777604777 | 0.042344194306523 | 0.148325812840229 | 0.940628248251265 | 0.866-1.022 | 4.92330227602834 | 2 | 0.0852940024667758 | 0.0178829575384695 | 0.345565739598485 | 99.2908493267768 | 129.245009817383 | 31.2179390274628 | 0.854903825670176 |
| HFpEFmeta | GCST90274771 | CD244 | Weighted_mode | 3 | -0.0634656296425152 | 0.0412627628916496 | 0.124027874678678 | 0.938506375545961 | 0.866-1.018 | 4.92330227602834 | 2 | 0.0852940024667758 | 0.0178829575384695 | 0.345565739598485 | 99.2908493267768 | 129.245009817383 | 31.2179390274628 | 0.854903825670176 |
| HFpEFmeta | GCST90274775 | CDCP1 | Egger | 5 | 0.0850984699308545 | 0.136383566226559 | 0.53265106196588 | 1.08882427787113 | 0.833-1.422 | 15.1265886560984 | 4 | 0.0044457381512752 | -0.0190660038419626 | 0.376242537916541 | 99.4361591084747 | 155.06966488374 | 49.4839476813318 | 0.871763295574686 |
| HFpEFmeta | GCST90274775 | CDCP1 | IVW_FE | 5 | -0.0211761646504938 | 0.032312804090673 | 0.512243063333892 | 0.97904647599645 | 0.919-1.043 | 15.1265886560984 | 4 | 0.0044457381512752 | -0.0190660038419626 | 0.376242537916541 | 99.4361591084747 | 155.06966488374 | 49.4839476813318 | 0.871763295574686 |
| HFpEFmeta | GCST90274775 | CDCP1 | IVW_RE | 5 | -0.0211761646504938 | 0.0628369577356502 | 0.736115581737345 | 0.97904647599645 | 0.866-1.107 | 15.1265886560984 | 4 | 0.0044457381512752 | -0.0190660038419626 | 0.376242537916541 | 99.4361591084747 | 155.06966488374 | 49.4839476813318 | 0.871763295574686 |
| HFpEFmeta | GCST90274775 | CDCP1 | Simple_mode | 5 | 0.050732794207822 | 0.0578611009794349 | 0.380593580948868 | 1.0520417440749 | 0.939-1.178 | 15.1265886560984 | 4 | 0.0044457381512752 | -0.0190660038419626 | 0.376242537916541 | 99.4361591084747 | 155.06966488374 | 49.4839476813318 | 0.871763295574686 |
| HFpEFmeta | GCST90274775 | CDCP1 | Weighted_median | 5 | 0.0155748348792607 | 0.0394125735450144 | 0.692714282038426 | 1.01569675475831 | 0.940-1.097 | 15.1265886560984 | 4 | 0.0044457381512752 | -0.0190660038419626 | 0.376242537916541 | 99.4361591084747 | 155.06966488374 | 49.4839476813318 | 0.871763295574686 |
| HFpEFmeta | GCST90274775 | CDCP1 | Weighted_mode | 5 | 0.02307713300291 | 0.0403141524962952 | 0.567028971188038 | 1.02334547021223 | 0.946-1.107 | 15.1265886560984 | 4 | 0.0044457381512752 | -0.0190660038419626 | 0.376242537916541 | 99.4361591084747 | 155.06966488374 | 49.4839476813318 | 0.871763295574686 |
| HFpEFmeta | GCST90274777 | CST5 | Egger | 5 | -0.0218877103932271 | 0.145771992407687 | 0.880646025276724 | 0.978350087430058 | 0.735-1.302 | 4.31272993656857 | 4 | 0.365333761077234 | 0.0084695268549359 | 0.615527157297838 | 97.5517391576807 | 72.2269412408816 | 29.8674959437534 | 0.694578003273233 |
| HFpEFmeta | GCST90274777 | CST5 | IVW_FE | 5 | 0.04717919270778 | 0.0419647205959476 | 0.260903389745909 | 1.04830984172916 | 0.966-1.138 | 4.31272993656857 | 4 | 0.365333761077234 | 0.0084695268549359 | 0.615527157297838 | 97.5517391576807 | 72.2269412408816 | 29.8674959437534 | 0.694578003273233 |
| HFpEFmeta | GCST90274777 | CST5 | IVW_RE | 5 | 0.04717919270778 | 0.0435743053024351 | 0.278928435527965 | 1.04830984172916 | 0.962-1.142 | 4.31272993656857 | 4 | 0.365333761077234 | 0.0084695268549359 | 0.615527157297838 | 97.5517391576807 | 72.2269412408816 | 29.8674959437534 | 0.694578003273233 |
| HFpEFmeta | GCST90274777 | CST5 | Simple_mode | 5 | 0.13255401498567 | 0.0846974881907746 | 0.117576138075304 | 1.1417406855304 | 0.967-1.348 | 4.31272993656857 | 4 | 0.365333761077234 | 0.0084695268549359 | 0.615527157297838 | 97.5517391576807 | 72.2269412408816 | 29.8674959437534 | 0.694578003273233 |
| HFpEFmeta | GCST90274777 | CST5 | Weighted_median | 5 | 0.0491462722701901 | 0.0521209596746523 | 0.345718124385065 | 1.05037398009051 | 0.948-1.163 | 4.31272993656857 | 4 | 0.365333761077234 | 0.0084695268549359 | 0.615527157297838 | 97.5517391576807 | 72.2269412408816 | 29.8674959437534 | 0.694578003273233 |
| HFpEFmeta | GCST90274777 | CST5 | Weighted_mode | 5 | 0.0346599354080561 | 0.0634166563239185 | 0.584692675282193 | 1.03526759108072 | 0.914-1.172 | 4.31272993656857 | 4 | 0.365333761077234 | 0.0084695268549359 | 0.615527157297838 | 97.5517391576807 | 72.2269412408816 | 29.8674959437534 | 0.694578003273233 |
| HFpEFmeta | GCST90274778 | CX3CL1 | Egger | 3 | -0.161405223013796 | 0.81903550237574 | 0.843774769285658 | 0.850947177852538 | 0.171-4.237 | 2.98414925364394 | 2 | 0.224905576058656 | -0.0047160430944511 | 0.959175364688965 | 98.1931579901743 | 38.7440487403356 | 31.3185322359396 | 0.378137590377034 |
| HFpEFmeta | GCST90274778 | CX3CL1 | IVW_FE | 3 | -0.202854703186912 | 0.0713107573778066 | 0.0044459156057577 | 0.816396852669391 | 0.710-0.939 | 2.98414925364394 | 2 | 0.224905576058656 | -0.0047160430944511 | 0.959175364688965 | 98.1931579901743 | 38.7440487403356 | 31.3185322359396 | 0.378137590377034 |
| HFpEFmeta | GCST90274778 | CX3CL1 | IVW_RE | 3 | -0.202854703186912 | 0.0871064514135844 | 0.0198689338014246 | 0.816396852669391 | 0.688-0.968 | 2.98414925364394 | 2 | 0.224905576058656 | -0.0047160430944511 | 0.959175364688965 | 98.1931579901743 | 38.7440487403356 | 31.3185322359396 | 0.378137590377034 |
| HFpEFmeta | GCST90274778 | CX3CL1 | Simple_mode | 3 | -0.0649442688342515 | 0.146053207144917 | 0.656564244277605 | 0.937119688694798 | 0.704-1.248 | 2.98414925364394 | 2 | 0.224905576058656 | -0.0047160430944511 | 0.959175364688965 | 98.1931579901743 | 38.7440487403356 | 31.3185322359396 | 0.378137590377034 |
| HFpEFmeta | GCST90274778 | CX3CL1 | Weighted_median | 3 | -0.184363839931219 | 0.0844959511218222 | 0.0291150581301945 | 0.831633167419972 | 0.705-0.981 | 2.98414925364394 | 2 | 0.224905576058656 | -0.0047160430944511 | 0.959175364688965 | 98.1931579901743 | 38.7440487403356 | 31.3185322359396 | 0.378137590377034 |
| HFpEFmeta | GCST90274778 | CX3CL1 | Weighted_mode | 3 | -0.313098357437968 | 0.0938337454812361 | 0.0008476868334884 | 0.731177992237975 | 0.608-0.879 | 2.98414925364394 | 2 | 0.224905576058656 | -0.0047160430944511 | 0.959175364688965 | 98.1931579901743 | 38.7440487403356 | 31.3185322359396 | 0.378137590377034 |
| HFpEFmeta | GCST90274782 | CXCL5 | Egger | 3 | 0.0817948213799152 | 0.0437855322948781 | 0.0617510984013459 | 1.08523312035067 | 0.996-1.182 | 1.2219158721746 | 2 | 0.542830622890028 | -0.0113106444151865 | 0.268993264136489 | 99.7718932051944 | 298.842813701909 | 52.655489809336 | 0.68884600199983 |
| HFpEFmeta | GCST90274782 | CXCL5 | IVW_FE | 3 | 0.0448169641617991 | 0.028250716857493 | 0.112648384256188 | 1.0458364168436 | 0.990-1.105 | 1.2219158721746 | 2 | 0.542830622890028 | -0.0113106444151865 | 0.268993264136489 | 99.7718932051944 | 298.842813701909 | 52.655489809336 | 0.68884600199983 |
| HFpEFmeta | GCST90274782 | CXCL5 | IVW_RE | 3 | 0.0448169641617991 | 0.028250716857493 | 0.112648384256188 | 1.0458364168436 | 0.990-1.105 | 1.2219158721746 | 2 | 0.542830622890028 | -0.0113106444151865 | 0.268993264136489 | 99.7718932051944 | 298.842813701909 | 52.655489809336 | 0.68884600199983 |
| HFpEFmeta | GCST90274782 | CXCL5 | Simple_mode | 3 | -0.0215973407933783 | 0.0550665994525408 | 0.694907485878101 | 0.978634211802001 | 0.879-1.090 | 1.2219158721746 | 2 | 0.542830622890028 | -0.0113106444151865 | 0.268993264136489 | 99.7718932051944 | 298.842813701909 | 52.655489809336 | 0.68884600199983 |
| HFpEFmeta | GCST90274782 | CXCL5 | Weighted_median | 3 | 0.0441367861520093 | 0.0291856463953885 | 0.130463371471412 | 1.04512530378018 | 0.987-1.107 | 1.2219158721746 | 2 | 0.542830622890028 | -0.0113106444151865 | 0.268993264136489 | 99.7718932051944 | 298.842813701909 | 52.655489809336 | 0.68884600199983 |
| HFpEFmeta | GCST90274782 | CXCL5 | Weighted_mode | 3 | 0.0595039646377203 | 0.030759840391733 | 0.0530554621995401 | 1.06130996868073 | 0.999-1.127 | 1.2219158721746 | 2 | 0.542830622890028 | -0.0113106444151865 | 0.268993264136489 | 99.7718932051944 | 298.842813701909 | 52.655489809336 | 0.68884600199983 |
| HFpEFmeta | GCST90274788 | FGF21 | Egger | 3 | -0.158476897106742 | 0.210236113887984 | 0.450966711768927 | 0.853442680558326 | 0.565-1.289 | 0.322645030748595 | 2 | 0.851017560595511 | 0.0135307538494657 | 0.604962240935506 | 99.1582112831081 | 79.230514290957 | 30.5124716553288 | 0.694578003273233 |

| outcome | gcst | gene | method | n_iv | beta | se | p | OR | OR_95CI | Q | Q_df | Q_p | egger_intercept | egger_intercept_p | I2_GX | mean_F | min_F | FDR |
|---|---|---|---|---|---|---|---|---|---|---|---|---|---|---|---|---|---|---|
| HFpEFmeta | GCST90274788 | FGF21 | IVW_FE | 3 | -0.0529372242123123 | 0.0507088954151816 | 0.296511508415852 | 0.948439549653336 | 0.859-1.048 | 0.322645030748595 | 2 | 0.851017560595511 | 0.0135307538494657 | 0.604962240935506 | 99.1582112831081 | 79.230514290957 | 30.5124716553288 | 0.694578003273233 |
| HFpEFmeta | GCST90274788 | FGF21 | IVW_RE | 3 | -0.0529372242123123 | 0.0507088954151816 | 0.296511508415852 | 0.948439549653336 | 0.859-1.048 | 0.322645030748595 | 2 | 0.851017560595511 | 0.0135307538494657 | 0.604962240935506 | 99.1582112831081 | 79.230514290957 | 30.5124716553288 | 0.694578003273233 |
| HFpEFmeta | GCST90274788 | FGF21 | Simple_mode | 3 | -0.0636344215367841 | 0.0697961755441014 | 0.361917246622589 | 0.93834797664565 | 0.818-1.076 | 0.322645030748595 | 2 | 0.851017560595511 | 0.0135307538494657 | 0.604962240935506 | 99.1582112831081 | 79.230514290957 | 30.5124716553288 | 0.694578003273233 |
| HFpEFmeta | GCST90274788 | FGF21 | Weighted_median | 3 | -0.0634559965639876 | 0.0548646223193011 | 0.247438993145337 | 0.93851541629512 | 0.843-1.045 | 0.322645030748595 | 2 | 0.851017560595511 | 0.0135307538494657 | 0.604962240935506 | 99.1582112831081 | 79.230514290957 | 30.5124716553288 | 0.694578003273233 |
| HFpEFmeta | GCST90274788 | FGF21 | Weighted_mode | 3 | -0.0649006325105263 | 0.0614636625820982 | 0.291005346351551 | 0.937160582045114 | 0.831-1.057 | 0.322645030748595 | 2 | 0.851017560595511 | 0.0135307538494657 | 0.604962240935506 | 99.1582112831081 | 79.230514290957 | 30.5124716553288 | 0.694578003273233 |
| HFpEFmeta | GCST90274790 | FGF5 | Egger | 3 | 0.0976625375770842 | 0.0951618044404307 | 0.304760211408643 | 1.10259063941079 | 0.915-1.329 | 7.4810235507743 | 2 | 0.0237419494762146 | -0.0205848117403156 | 0.570676988731284 | 99.3311299667387 | 598.027828072021 | 33.1336513129144 | 0.68884600199983 |
| HFpEFmeta | GCST90274790 | FGF5 | IVW_FE | 3 | 0.0496211429602422 | 0.0182148253603149 | 0.0064454077177334 | 1.05087289035681 | 1.014-1.089 | 7.4810235507743 | 2 | 0.0237419494762146 | -0.0205848117403156 | 0.570676988731284 | 99.3311299667387 | 598.027828072021 | 33.1336513129144 | 0.68884600199983 |
| HFpEFmeta | GCST90274790 | FGF5 | IVW_RE | 3 | 0.0496211429602422 | 0.0352282058021568 | 0.158964461999961 | 1.05087289035681 | 0.981-1.126 | 7.4810235507743 | 2 | 0.0237419494762146 | -0.0205848117403156 | 0.570676988731284 | 99.3311299667387 | 598.027828072021 | 33.1336513129144 | 0.68884600199983 |
| HFpEFmeta | GCST90274790 | FGF5 | Simple_mode | 3 | 0.0903845594438898 | 0.0403864349319295 | 0.0252215103678694 | 1.09459513967615 | 1.011-1.185 | 7.4810235507743 | 2 | 0.0237419494762146 | -0.0205848117403156 | 0.570676988731284 | 99.3311299667387 | 598.027828072021 | 33.1336513129144 | 0.68884600199983 |
| HFpEFmeta | GCST90274790 | FGF5 | Weighted_median | 3 | 0.0527898895885591 | 0.0189958702752981 | 0.0054523290151737 | 1.05420812174578 | 1.016-1.094 | 7.4810235507743 | 2 | 0.0237419494762146 | -0.0205848117403156 | 0.570676988731284 | 99.3311299667387 | 598.027828072021 | 33.1336513129144 | 0.68884600199983 |
| HFpEFmeta | GCST90274790 | FGF5 | Weighted_mode | 3 | 0.0578020493086219 | 0.0193009032884841 | 0.0027463864722454 | 1.05950524515504 | 1.020-1.100 | 7.4810235507743 | 2 | 0.0237419494762146 | -0.0205848117403156 | 0.570676988731284 | 99.3311299667387 | 598.027828072021 | 33.1336513129144 | 0.68884600199983 |
| HFpEFmeta | GCST90274791 | FLT3LG | Egger | 3 | 0.0301845656562627 | 0.263604546107311 | 0.908835898016843 | 1.03064473802285 | 0.615-1.728 | 0.522570269929246 | 2 | 0.770061316902009 | -0.0101253856290704 | 0.675385227983952 | 98.3875514790836 | 53.9002636506141 | 31.5861426596959 | 0.694578003273233 |
| HFpEFmeta | GCST90274791 | FLT3LG | IVW_FE | 3 | -0.0773290125920907 | 0.0597767125909916 | 0.19579288555041 | 0.925585274293732 | 0.823-1.041 | 0.522570269929246 | 2 | 0.770061316902009 | -0.0101253856290704 | 0.675385227983952 | 98.3875514790836 | 53.9002636506141 | 31.5861426596959 | 0.694578003273233 |
| HFpEFmeta | GCST90274791 | FLT3LG | IVW_RE | 3 | -0.0773290125920907 | 0.0597767125909916 | 0.19579288555041 | 0.925585274293732 | 0.823-1.041 | 0.522570269929246 | 2 | 0.770061316902009 | -0.0101253856290704 | 0.675385227983952 | 98.3875514790836 | 53.9002636506141 | 31.5861426596959 | 0.694578003273233 |
| HFpEFmeta | GCST90274791 | FLT3LG | Simple_mode | 3 | -0.0537587239972959 | 0.0804530337732986 | 0.504005881278819 | 0.947660726712465 | 0.809-1.110 | 0.522570269929246 | 2 | 0.770061316902009 | -0.0101253856290704 | 0.675385227983952 | 98.3875514790836 | 53.9002636506141 | 31.5861426596959 | 0.694578003273233 |
| HFpEFmeta | GCST90274791 | FLT3LG | Weighted_median | 3 | -0.0544021504201827 | 0.066894305963073 | 0.416071686247122 | 0.947051172883515 | 0.831-1.080 | 0.522570269929246 | 2 | 0.770061316902009 | -0.0101253856290704 | 0.675385227983952 | 98.3875514790836 | 53.9002636506141 | 31.5861426596959 | 0.694578003273233 |
| HFpEFmeta | GCST90274791 | FLT3LG | Weighted_mode | 3 | -0.0524288375337456 | 0.0712298783538887 | 0.461699538651901 | 0.948921846272006 | 0.825-1.091 | 0.522570269929246 | 2 | 0.770061316902009 | -0.0101253856290704 | 0.675385227983952 | 98.3875514790836 | 53.9002636506141 | 31.5861426596959 | 0.694578003273233 |
| HFpEFmeta | GCST90274798 | IL12B | Egger | 8 | -0.0047656553021125 | 0.0299430024745065 | 0.873544737443668 | 0.995245682415415 | 0.939-1.055 | 7.33976236326011 | 7 | 0.394381353989287 | -0.0069841284335179 | 0.232880192947336 | 99.6313294071158 | 247.64236639246 | 31.6832529843894 | 0.68884600199983 |
| HFpEFmeta | GCST90274798 | IL12B | IVW_FE | 8 | -0.0307595021984799 | 0.0205381741746454 | 0.134217809048756 | 0.969708757859068 | 0.931-1.010 | 7.33976236326011 | 7 | 0.394381353989287 | -0.0069841284335179 | 0.232880192947336 | 99.6313294071158 | 247.64236639246 | 31.6832529843894 | 0.68884600199983 |
| HFpEFmeta | GCST90274798 | IL12B | IVW_RE | 8 | -0.0307595021984799 | 0.0210307040617854 | 0.14357693567546 | 0.969708757859068 | 0.931-1.011 | 7.33976236326011 | 7 | 0.394381353989287 | -0.0069841284335179 | 0.232880192947336 | 99.6313294071158 | 247.64236639246 | 31.6832529843894 | 0.68884600199983 |
| HFpEFmeta | GCST90274798 | IL12B | Simple_mode | 8 | -0.0292078531304903 | 0.0657480844599692 | 0.656869910111123 | 0.971214573496018 | 0.854-1.105 | 7.33976236326011 | 7 | 0.394381353989287 | -0.0069841284335179 | 0.232880192947336 | 99.6313294071158 | 247.64236639246 | 31.6832529843894 | 0.68884600199983 |
| HFpEFmeta | GCST90274798 | IL12B | Weighted_median | 8 | -0.0177218891298554 | 0.0222727675208012 | 0.426220835210085 | 0.982434220004098 | 0.940-1.026 | 7.33976236326011 | 7 | 0.394381353989287 | -0.0069841284335179 | 0.232880192947336 | 99.6313294071158 | 247.64236639246 | 31.6832529843894 | 0.68884600199983 |
| HFpEFmeta | GCST90274798 | IL12B | Weighted_mode | 8 | -0.0164480569046863 | 0.0227250807560147 | 0.469198163042005 | 0.983686473783927 | 0.941-1.028 | 7.33976236326011 | 7 | 0.394381353989287 | -0.0069841284335179 | 0.232880192947336 | 99.6313294071158 | 247.64236639246 | 31.6832529843894 | 0.68884600199983 |
| HFpEFmeta | GCST90274833 | KITLG | Egger | 8 | 0.119900153832694 | 0.0630631796274682 | 0.0572666101275434 | 1.12738428096006 | 0.996-1.276 | 13.8908970344368 | 7 | 0.0531562315320724 | -0.0219474837657639 | 0.0079188411110688 | 99.1252708549238 | 101.172954729819 | 33.5829750067186 | 0.854903825670176 |
| HFpEFmeta | GCST90274833 | KITLG | IVW_FE | 8 | -0.0272854803479646 | 0.0291582788706414 | 0.34939095437858 | 0.973083405678635 | 0.919-1.030 | 13.8908970344368 | 7 | 0.0531562315320724 | -0.0219474837657639 | 0.0079188411110688 | 99.1252708549238 | 101.172954729819 | 33.5829750067186 | 0.854903825670176 |
| HFpEFmeta | GCST90274833 | KITLG | IVW_RE | 8 | -0.0272854803479646 | 0.041075041539329 | 0.506508755000653 | 0.973083405678635 | 0.898-1.055 | 13.8908970344368 | 7 | 0.0531562315320724 | -0.0219474837657639 | 0.0079188411110688 | 99.1252708549238 | 101.172954729819 | 33.5829750067186 | 0.854903825670176 |
| HFpEFmeta | GCST90274833 | KITLG | Simple_mode | 8 | -0.0035890661804352 | 0.0534016521782827 | 0.946415401770146 | 0.996417366819134 | 0.897-1.106 | 13.8908970344368 | 7 | 0.0531562315320724 | -0.0219474837657639 | 0.0079188411110688 | 99.1252708549238 | 101.172954729819 | 33.5829750067186 | 0.854903825670176 |
| HFpEFmeta | GCST90274833 | KITLG | Weighted_median | 8 | 0.0132024470327623 | 0.0360254470339454 | 0.714010222383005 | 1.01328998414708 | 0.944-1.087 | 13.8908970344368 | 7 | 0.0531562315320724 | -0.0219474837657639 | 0.0079188411110688 | 99.1252708549238 | 101.172954729819 | 33.5829750067186 | 0.854903825670176 |
| HFpEFmeta | GCST90274833 | KITLG | Weighted_mode | 8 | 0.0143754050981325 | 0.0364200023649943 | 0.693055585011776 | 1.01447922813686 | 0.945-1.090 | 13.8908970344368 | 7 | 0.0531562315320724 | -0.0219474837657639 | 0.0079188411110688 | 99.1252708549238 | 101.172954729819 | 33.5829750067186 | 0.854903825670176 |
| HFpEFmeta | GCST90274826 | MMP1 | Egger | 4 | 0.249924338672094 | 0.191676957030433 | 0.192273454402233 | 1.28392826929485 | 0.882-1.869 | 2.50018545752303 | 3 | 0.475257567948097 | -0.0300605362544305 | 0.144244607440033 | 98.1734012502986 | 42.4474991945637 | 31.2179390274628 | 0.871763295574686 |
| HFpEFmeta | GCST90274826 | MMP1 | IVW_FE | 4 | -0.0165543213144274 | 0.058601959120109 | 0.777569724943066 | 0.983581948475179 | 0.877-1.103 | 2.50018545752303 | 3 | 0.475257567948097 | -0.0300605362544305 | 0.144244607440033 | 98.1734012502986 | 42.4474991945637 | 31.2179390274628 | 0.871763295574686 |
| HFpEFmeta | GCST90274826 | MMP1 | IVW_RE | 4 | -0.0165543213144274 | 0.058601959120109 | 0.777569724943066 | 0.983581948475179 | 0.877-1.103 | 2.50018545752303 | 3 | 0.475257567948097 | -0.0300605362544305 | 0.144244607440033 | 98.1734012502986 | 42.4474991945637 | 31.2179390274628 | 0.871763295574686 |
| HFpEFmeta | GCST90274826 | MMP1 | Simple_mode | 4 | 0.0213687084280614 | 0.0985738308501293 | 0.828380800158992 | 1.0215986542389 | 0.842-1.239 | 2.50018545752303 | 3 | 0.475257567948097 | -0.0300605362544305 | 0.144244607440033 | 98.1734012502986 | 42.4474991945637 | 31.2179390274628 | 0.871763295574686 |
| HFpEFmeta | GCST90274826 | MMP1 | Weighted_median | 4 | 0.0112457103683133 | 0.0709301795655961 | 0.874026419410478 | 1.0113091810704 | 0.880-1.162 | 2.50018545752303 | 3 | 0.475257567948097 | -0.0300605362544305 | 0.144244607440033 | 98.1734012502986 | 42.4474991945637 | 31.2179390274628 | 0.871763295574686 |
| HFpEFmeta | GCST90274826 | MMP1 | Weighted_mode | 4 | 0.0246592273466843 | 0.0798326270977808 | 0.75740780376691 | 1.02496578069643 | 0.877-1.199 | 2.50018545752303 | 3 | 0.475257567948097 | -0.0300605362544305 | 0.144244607440033 | 98.1734012502986 | 42.4474991945637 | 31.2179390274628 | 0.871763295574686 |
| HFpEFmeta | GCST90274831 | OSM | Egger | 3 | -0.285333000525869 | 0.277572894535723 | 0.30397005412662 | 0.751763874867792 | 0.436-1.295 | 1.26568018415151 | 2 | 0.531081337196692 | 0.0340175106201986 | 0.318522559747428 | 98.2766949873406 | 58.3030393237461 | 30.1061922644664 | 0.871763295574686 |
| HFpEFmeta | GCST90274831 | OSM | IVW_FE | 3 | -0.0146555829336747 | 0.0584168553334923 | 0.801907387090208 | 0.985451287402535 | 0.879-1.105 | 1.26568018415151 | 2 | 0.531081337196692 | 0.0340175106201986 | 0.318522559747428 | 98.2766949873406 | 58.3030393237461 | 30.1061922644664 | 0.871763295574686 |
| HFpEFmeta | GCST90274831 | OSM | IVW_RE | 3 | -0.0146555829336747 | 0.0584168553334923 | 0.801907387090208 | 0.985451287402535 | 0.879-1.105 | 1.26568018415151 | 2 | 0.531081337196692 | 0.0340175106201986 | 0.318522559747428 | 98.2766949873406 | 58.3030393237461 | 30.1061922644664 | 0.871763295574686 |
| HFpEFmeta | GCST90274831 | OSM | Simple_mode | 3 | -0.0058112648115764 | 0.0936126580219256 | 0.950500901878802 | 0.994205587926734 | 0.828-1.194 | 1.26568018415151 | 2 | 0.531081337196692 | 0.0340175106201986 | 0.318522559747428 | 98.2766949873406 | 58.3030393237461 | 30.1061922644664 | 0.871763295574686 |
| HFpEFmeta | GCST90274831 | OSM | Weighted_median | 3 | -0.0062547286435186 | 0.0676404187858588 | 0.92632440104934 | 0.993764791452844 | 0.870-1.135 | 1.26568018415151 | 2 | 0.531081337196692 | 0.0340175106201986 | 0.318522559747428 | 98.2766949873406 | 58.3030393237461 | 30.1061922644664 | 0.871763295574686 |
| HFpEFmeta | GCST90274831 | OSM | Weighted_mode | 3 | 0.0297867600688806 | 0.0963655165803822 | 0.757244047081048 | 1.03023482332605 | 0.853-1.244 | 1.26568018415151 | 2 | 0.531081337196692 | 0.0340175106201986 | 0.318522559747428 | 98.2766949873406 | 58.3030393237461 | 30.1061922644664 | 0.871763295574686 |
| HFpEFmeta | GCST90274847 | PLAU | Egger | 4 | 0.615499432718904 | 1.12756544712013 | 0.585158177808046 | 1.85058060930403 | 0.203-16.870 | 4.0281361361565 | 3 | 0.258441919813008 | -0.0608241250157776 | 0.563187126551078 | 0 | 55.1319056512752 | 40.4527603101732 | 0.854903825670176 |
| HFpEFmeta | GCST90274847 | PLAU | IVW_FE | 4 | -0.0350081079948881 | 0.0552919404801669 | 0.526635505960763 | 0.965597587165527 | 0.866-1.076 | 4.0281361361565 | 3 | 0.258441919813008 | -0.0608241250157776 | 0.563187126551078 | 0 | 55.1319056512752 | 40.4527603101732 | 0.854903825670176 |
| HFpEFmeta | GCST90274847 | PLAU | IVW_RE | 4 | -0.0350081079948881 | 0.0640697861362261 | 0.584786967844996 | 0.965597587165527 | 0.852-1.095 | 4.0281361361565 | 3 | 0.258441919813008 | -0.0608241250157776 | 0.563187126551078 | 0 | 55.1319056512752 | 40.4527603101732 | 0.854903825670176 |
| HFpEFmeta | GCST90274847 | PLAU | Simple_mode | 4 | 0.0546852780425095 | 0.115590491806511 | 0.636145438875956 | 1.05620815046471 | 0.842-1.325 | 4.0281361361565 | 3 | 0.258441919813008 | -0.0608241250157776 | 0.563187126551078 | 0 | 55.1319056512752 | 40.4527603101732 | 0.854903825670176 |
| HFpEFmeta | GCST90274847 | PLAU | Weighted_median | 4 | -0.0136020879844244 | 0.0676070262384111 | 0.84054734610017 | 0.98649000240098 | 0.864-1.126 | 4.0281361361565 | 3 | 0.258441919813008 | -0.0608241250157776 | 0.563187126551078 | 0 | 55.1319056512752 | 40.4527603101732 | 0.854903825670176 |
| HFpEFmeta | GCST90274847 | PLAU | Weighted_mode | 4 | 0.0546852780425095 | 0.113484773483831 | 0.629895980976232 | 1.05620815046471 | 0.846-1.319 | 4.0281361361565 | 3 | 0.258441919813008 | -0.0608241250157776 | 0.563187126551078 | 0 | 55.1319056512752 | 40.4527603101732 | 0.854903825670176 |
| HFpEFmeta | GCST90274835 | SLAMF1 | Egger | 4 | -0.172093604127097 | 0.0971994596405841 | 0.0766405268265651 | 0.841900364131445 | 0.696-1.019 | 3.61815844417417 | 3 | 0.305757600964414 | 0.0168962365896295 | 0.1636530814398 | 99.0415260905777 | 79.895593326166 | 35.1479591836735 | 0.694578003273233 |
| HFpEFmeta | GCST90274835 | SLAMF1 | IVW_FE | 4 | -0.0524368619289166 | 0.0454752690450184 | 0.248875395594661 | 0.948914231778676 | 0.868-1.037 | 3.61815844417417 | 3 | 0.305757600964414 | 0.0168962365896295 | 0.1636530814398 | 99.0415260905777 | 79.895593326166 | 35.1479591836735 | 0.694578003273233 |
| HFpEFmeta | GCST90274835 | SLAMF1 | IVW_RE | 4 | -0.0524368619289166 | 0.0499411387043207 | 0.293730391228375 | 0.948914231778676 | 0.860-1.046 | 3.61815844417417 | 3 | 0.305757600964414 | 0.0168962365896295 | 0.1636530814398 | 99.0415260905777 | 79.895593326166 | 35.1479591836735 | 0.694578003273233 |
| HFpEFmeta | GCST90274835 | SLAMF1 | Simple_mode | 4 | -0.0808236784254129 | 0.0861543071130991 | 0.348179167176675 | 0.922356308424378 | 0.779-1.092 | 3.61815844417417 | 3 | 0.305757600964414 | 0.0168962365896295 | 0.1636530814398 | 99.0415260905777 | 79.895593326166 | 35.1479591836735 | 0.694578003273233 |
| HFpEFmeta | GCST90274835 | SLAMF1 | Weighted_median | 4 | -0.0702394754556255 | 0.0515083739277858 | 0.172677250252125 | 0.93217056120466 | 0.843-1.031 | 3.61815844417417 | 3 | 0.305757600964414 | 0.0168962365896295 | 0.1636530814398 | 99.0415260905777 | 79.895593326166 | 35.1479591836735 | 0.694578003273233 |
| HFpEFmeta | GCST90274835 | SLAMF1 | Weighted_mode | 4 | -0.0823583408826789 | 0.052613220972578 | 0.117499816681017 | 0.920941888431849 | 0.831-1.021 | 3.61815844417417 | 3 | 0.305757600964414 | 0.0168962365896295 | 0.1636530814398 | 99.0415260905777 | 79.895593326166 | 35.1479591836735 | 0.694578003273233 |
| HFpEFmeta | GCST90274836 | SULT1A1 | Egger | 3 | -0.119357599451872 | 0.23598066086514 | 0.613001279729466 | 0.887490377937526 | 0.559-1.409 | 3.38901402258971 | 2 | 0.183689763688351 | 0.0042946037485792 | 0.906880526632259 | 93.1349005594006 | 125.464550072996 | 29.8173476454294 | 0.438525466418685 |
| HFpEFmeta | GCST90274836 | SULT1A1 | IVW_FE | 3 | -0.0928808638490101 | 0.0364995870549867 | 0.0109368529411124 | 0.911302062849307 | 0.848-0.979 | 3.38901402258971 | 2 | 0.183689763688351 | 0.0042946037485792 | 0.906880526632259 | 93.1349005594006 | 125.464550072996 | 29.8173476454294 | 0.438525466418685 |
| HFpEFmeta | GCST90274836 | SULT1A1 | IVW_RE | 3 | -0.0928808638490101 | 0.047512691832777 | 0.0505990922790791 | 0.911302062849307 | 0.830-1.000 | 3.38901402258971 | 2 | 0.183689763688351 | 0.0042946037485792 | 0.906880526632259 | 93.1349005594006 | 125.464550072996 | 29.8173476454294 | 0.438525466418685 |
| HFpEFmeta | GCST90274836 | SULT1A1 | Simple_mode | 3 | -0.120969686931709 | 0.0842618987632806 | 0.151105027455212 | 0.886060818407885 | 0.751-1.045 | 3.38901402258971 | 2 | 0.183689763688351 | 0.0042946037485792 | 0.906880526632259 | 93.1349005594006 | 125.464550072996 | 29.8173476454294 | 0.438525466418685 |
| HFpEFmeta | GCST90274836 | SULT1A1 | Weighted_median | 3 | -0.109331226423656 | 0.0467024010333672 | 0.0192311682588021 | 0.896433445874203 | 0.818-0.982 | 3.38901402258971 | 2 | 0.183689763688351 | 0.0042946037485792 | 0.906880526632259 | 93.1349005594006 | 125.464550072996 | 29.8173476454294 | 0.438525466418685 |
| HFpEFmeta | GCST90274836 | SULT1A1 | Weighted_mode | 3 | -0.148133440240236 | 0.0735347055885053 | 0.0439602373544876 | 0.862316039604891 | 0.747-0.996 | 3.38901402258971 | 2 | 0.183689763688351 | 0.0042946037485792 | 0.906880526632259 | 93.1349005594006 | 125.464550072996 | 29.8173476454294 | 0.438525466418685 |
| HFpEFmeta | GCST90274843 | TNFSF10 | Egger | 3 | 0.0561540352423837 | 0.264319649300724 | 0.831757971474815 | 1.05776060359955 | 0.630-1.776 | 13.5347344007672 | 2 | 0.0011507202821307 | -0.0084963054253574 | 0.817374339648706 | 98.155433330319 | 101.797601117176 | 30.8119074978455 | 0.950030106369361 |
| HFpEFmeta | GCST90274843 | TNFSF10 | IVW_FE | 3 | 0.0071728820099281 | 0.0439978294748437 | 0.870496319588462 | 1.00719866874629 | 0.924-1.098 | 13.5347344007672 | 2 | 0.0011507202821307 | -0.0084963054253574 | 0.817374339648706 | 98.155433330319 | 101.797601117176 | 30.8119074978455 | 0.950030106369361 |
| HFpEFmeta | GCST90274843 | TNFSF10 | IVW_RE | 3 | 0.0071728820099281 | 0.114456674434647 | 0.950030106369361 | 1.00719866874629 | 0.805-1.260 | 13.5347344007672 | 2 | 0.0011507202821307 | -0.0084963054253574 | 0.817374339648706 | 98.155433330319 | 101.797601117176 | 30.8119074978455 | 0.950030106369361 |
| HFpEFmeta | GCST90274843 | TNFSF10 | Simple_mode | 3 | 0.11120842879636 | 0.0817912692518666 | 0.173937109474718 | 1.11762782840289 | 0.952-1.312 | 13.5347344007672 | 2 | 0.0011507202821307 | -0.0084963054253574 | 0.817374339648706 | 98.155433330319 | 101.797601117176 | 30.8119074978455 | 0.950030106369361 |
| HFpEFmeta | GCST90274843 | TNFSF10 | Weighted_median | 3 | 0.0199819049118514 | 0.0489901939731392 | 0.68336500491249 | 1.0201828795606 | 0.927-1.123 | 13.5347344007672 | 2 | 0.0011507202821307 | -0.0084963054253574 | 0.817374339648706 | 98.155433330319 | 101.797601117176 | 30.8119074978455 | 0.950030106369361 |
| HFpEFmeta | GCST90274843 | TNFSF10 | Weighted_mode | 3 | 0.0376054084937632 | 0.049733064501394 | 0.449562259021078 | 1.03832143921261 | 0.942-1.145 | 13.5347344007672 | 2 | 0.0011507202821307 | -0.0084963054253574 | 0.817374339648706 | 98.155433330319 | 101.797601117176 | 30.8119074978455 | 0.950030106369361 |
| HFpEFmeta | GCST90274844 | TNFSF11 | Egger | 3 | 0.206192008899861 | 0.233496688967681 | 0.377202876393865 | 1.22898915819814 | 0.778-1.942 | 1.794577978736 | 2 | 0.4076733698197 | -0.0398471956318346 | 0.195086813638235 | 99.3807221961648 | 125.860629074053 | 87.4869946492271 | 0.378137590377034 |
| HFpEFmeta | GCST90274844 | TNFSF11 | IVW_FE | 3 | -0.0914339273541851 | 0.0418979923329812 | 0.0290875069520795 | 0.912621613484618 | 0.841-0.991 | 1.794577978736 | 2 | 0.4076733698197 | -0.0398471956318346 | 0.195086813638235 | 99.3807221961648 | 125.860629074053 | 87.4869946492271 | 0.378137590377034 |
| HFpEFmeta | GCST90274844 | TNFSF11 | IVW_RE | 3 | -0.0914339273541851 | 0.0418979923329812 | 0.0290875069520795 | 0.912621613484618 | 0.841-0.991 | 1.794577978736 | 2 | 0.4076733698197 | -0.0398471956318346 | 0.195086813638235 | 99.3807221961648 | 125.860629074053 | 87.4869946492271 | 0.378137590377034 |
| HFpEFmeta | GCST90274844 | TNFSF11 | Simple_mode | 3 | -0.149375419383084 | 0.0721317419591208 | 0.0383709996432103 | 0.861245725860413 | 0.748-0.992 | 1.794577978736 | 2 | 0.4076733698197 | -0.0398471956318346 | 0.195086813638235 | 99.3807221961648 | 125.860629074053 | 87.4869946492271 | 0.378137590377034 |
| HFpEFmeta | GCST90274844 | TNFSF11 | Weighted_median | 3 | -0.104631574853164 | 0.0472741191954429 | 0.0268773094384426 | 0.900656285891919 | 0.821-0.988 | 1.794577978736 | 2 | 0.4076733698197 | -0.0398471956318346 | 0.195086813638235 | 99.3807221961648 | 125.860629074053 | 87.4869946492271 | 0.378137590377034 |
| HFpEFmeta | GCST90274844 | TNFSF11 | Weighted_mode | 3 | -0.0376877537506013 | 0.0519263360979625 | 0.467965885519989 | 0.963013591332284 | 0.870-1.066 | 1.794577978736 | 2 | 0.4076733698197 | -0.0398471956318346 | 0.195086813638235 | 99.3807221961648 | 125.860629074053 | 87.4869946492271 | 0.378137590377034 |
| HFpEFmeta | GCST90274846 | TNFSF12 | Egger | 3 | -0.646855035730939 | 0.592483435764811 | 0.274934657289824 | 0.523690176509602 | 0.164-1.673 | 8.52643139661388 | 2 | 0.0140769622853655 | 0.0523277555518892 | 0.368007850471026 | 75.3541299716556 | 50.6837419398549 | 30.647296 | 0.694578003273233 |
| HFpEFmeta | GCST90274846 | TNFSF12 | IVW_FE | 3 | -0.12750955883388 | 0.0621732033612551 | 0.0402789797068024 | 0.88028500129591 | 0.779-0.994 | 8.52643139661388 | 2 | 0.0140769622853655 | 0.0523277555518892 | 0.368007850471026 | 75.3541299716556 | 50.6837419398549 | 30.647296 | 0.694578003273233 |
| HFpEFmeta | GCST90274846 | TNFSF12 | IVW_RE | 3 | -0.12750955883388 | 0.128372469969314 | 0.320574463049185 | 0.88028500129591 | 0.684-1.132 | 8.52643139661388 | 2 | 0.0140769622853655 | 0.0523277555518892 | 0.368007850471026 | 75.3541299716556 | 50.6837419398549 | 30.647296 | 0.694578003273233 |
| HFpEFmeta | GCST90274846 | TNFSF12 | Simple_mode | 3 | -0.0211963628374361 | 0.141975697605941 | 0.881320298812873 | 0.97902670123241 | 0.741-1.293 | 8.52643139661388 | 2 | 0.0140769622853655 | 0.0523277555518892 | 0.368007850471026 | 75.3541299716556 | 50.6837419398549 | 30.647296 | 0.694578003273233 |
| HFpEFmeta | GCST90274846 | TNFSF12 | Weighted_median | 3 | -0.130392810830336 | 0.0832276475571551 | 0.11718467513317 | 0.877750573261573 | 0.746-1.033 | 8.52643139661388 | 2 | 0.0140769622853655 | 0.0523277555518892 | 0.368007850471026 | 75.3541299716556 | 50.6837419398549 | 30.647296 | 0.694578003273233 |
| HFpEFmeta | GCST90274846 | TNFSF12 | Weighted_mode | 3 | -0.1442482094167 | 0.132883709983785 | 0.277690462638517 | 0.865672853236894 | 0.667-1.123 | 8.52643139661388 | 2 | 0.0140769622853655 | 0.0523277555518892 | 0.368007850471026 | 75.3541299716556 | 50.6837419398549 | 30.647296 | 0.694578003273233 |

| outcome | gcst | gene | method | n_iv | beta | se | p | OR | OR_95CI | Q | Q_df | Q_p | egger_intercept | egger_intercept_p | I2_GX | mean_F | min_F | FDR |
|---|---|---|---|---|---|---|---|---|---|---|---|---|---|---|---|---|---|---|
| HFpEF_BBJ | GCST90274764 | CCL11 | Egger | 4 | -0.0273416675575216 | 0.818777934005951 | 0.973360981364171 | 0.973028732373388 | 0.196-4.843 | 2.71638053814425 | 3 | 0.437450767208152 | 0.0037901412535361 | 0.958536499750126 | 98.34842892026 | 45.596459864369 | 37.8271242014812 | 0.995019760679825 |
| HFpEF_BBJ | GCST90274764 | CCL11 | IVW_FE | 4 | 0.0144683683609005 | 0.132115878756704 | 0.91279583861269 | 1.01457354181971 | 0.783-1.314 | 2.71638053814425 | 3 | 0.437450767208152 | 0.0037901412535361 | 0.958536499750126 | 98.34842892026 | 45.596459864369 | 37.8271242014812 | 0.995019760679825 |
| HFpEF_BBJ | GCST90274764 | CCL11 | IVW_RE | 4 | 0.0144683683609005 | 0.132115878756704 | 0.91279583861269 | 1.01457354181971 | 0.783-1.314 | 2.71638053814425 | 3 | 0.437450767208152 | 0.0037901412535361 | 0.958536499750126 | 98.34842892026 | 45.596459864369 | 37.8271242014812 | 0.995019760679825 |
| HFpEF_BBJ | GCST90274764 | CCL11 | Simple_mode | 4 | -0.0296616693760311 | 0.246625837996892 | 0.904269332863145 | 0.970773920539957 | 0.599-1.574 | 2.71638053814425 | 3 | 0.437450767208152 | 0.0037901412535361 | 0.958536499750126 | 98.34842892026 | 45.596459864369 | 37.8271242014812 | 0.995019760679825 |
| HFpEF_BBJ | GCST90274764 | CCL11 | Weighted_median | 4 | -0.0025651476575475 | 0.16464684552325 | 0.9875697046561 | 0.997438139522404 | 0.722-1.377 | 2.71638053814425 | 3 | 0.437450767208152 | 0.0037901412535361 | 0.958536499750126 | 98.34842892026 | 45.596459864369 | 37.8271242014812 | 0.995019760679825 |
| HFpEF_BBJ | GCST90274764 | CCL11 | Weighted_mode | 4 | -0.0348951272540081 | 0.206340235114161 | 0.865706573894772 | 0.965706687259305 | 0.644-1.447 | 2.71638053814425 | 3 | 0.437450767208152 | 0.0037901412535361 | 0.958536499750126 | 98.34842892026 | 45.596459864369 | 37.8271242014812 | 0.995019760679825 |
| HFpEF_BBJ | GCST90274824 | CCL13 | Egger | 5 | -0.0607144648677866 | 0.123621992006046 | 0.623334527642496 | 0.941091916220625 | 0.739-1.199 | 1.70201193843012 | 4 | 0.790352120424482 | 0.0045590166589098 | 0.844139993687966 | 99.1794980836811 | 176.101261713165 | 81.5422579003901 | 0.942265745915417 |
| HFpEF_BBJ | GCST90274824 | CCL13 | IVW_FE | 5 | -0.0388579994234604 | 0.0540668029797864 | 0.472323639022335 | 0.961887287998461 | 0.865-1.069 | 1.70201193843012 | 4 | 0.790352120424482 | 0.0045590166589098 | 0.844139993687966 | 99.1794980836811 | 176.101261713165 | 81.5422579003901 | 0.942265745915417 |
| HFpEF_BBJ | GCST90274824 | CCL13 | IVW_RE | 5 | -0.0388579994234604 | 0.0540668029797864 | 0.472323639022335 | 0.961887287998461 | 0.865-1.069 | 1.70201193843012 | 4 | 0.790352120424482 | 0.0045590166589098 | 0.844139993687966 | 99.1794980836811 | 176.101261713165 | 81.5422579003901 | 0.942265745915417 |
| HFpEF_BBJ | GCST90274824 | CCL13 | Simple_mode | 5 | -0.0483902971632151 | 0.0874173402465481 | 0.57988349759352 | 0.952761854251129 | 0.803-1.131 | 1.70201193843012 | 4 | 0.790352120424482 | 0.0045590166589098 | 0.844139993687966 | 99.1794980836811 | 176.101261713165 | 81.5422579003901 | 0.942265745915417 |
| HFpEF_BBJ | GCST90274824 | CCL13 | Weighted_median | 5 | -0.0506784613814189 | 0.0643349803646726 | 0.430855860513066 | 0.950584270951953 | 0.838-1.078 | 1.70201193843012 | 4 | 0.790352120424482 | 0.0045590166589098 | 0.844139993687966 | 99.1794980836811 | 176.101261713165 | 81.5422579003901 | 0.942265745915417 |
| HFpEF_BBJ | GCST90274824 | CCL13 | Weighted_mode | 5 | -0.0514149779767554 | 0.0747263665418473 | 0.491425496374498 | 0.949884407623246 | 0.820-1.100 | 1.70201193843012 | 4 | 0.790352120424482 | 0.0045590166589098 | 0.844139993687966 | 99.1794980836811 | 176.101261713165 | 81.5422579003901 | 0.942265745915417 |
| HFpEF_BBJ | GCST90274765 | CCL19 | Egger | 3 | -0.067323830032596 | 0.132031616712635 | 0.610116700147183 | 0.93489240607399 | 0.722-1.211 | 1.63173150583612 | 2 | 0.442256276909488 | 0.0448270737659988 | 0.373729175339608 | 99.6143469392923 | 181.950528382943 | 74.162491349481 | 0.942265745915417 |
| HFpEF_BBJ | GCST90274765 | CCL19 | IVW_FE | 3 | 0.0424736558601984 | 0.0468605736460775 | 0.36473284541105 | 1.04338856883729 | 0.952-1.144 | 1.63173150583612 | 2 | 0.442256276909488 | 0.0448270737659988 | 0.373729175339608 | 99.6143469392923 | 181.950528382943 | 74.162491349481 | 0.942265745915417 |
| HFpEF_BBJ | GCST90274765 | CCL19 | IVW_RE | 3 | 0.0424736558601984 | 0.0468605736460775 | 0.36473284541105 | 1.04338856883729 | 0.952-1.144 | 1.63173150583612 | 2 | 0.442256276909488 | 0.0448270737659988 | 0.373729175339608 | 99.6143469392923 | 181.950528382943 | 74.162491349481 | 0.942265745915417 |
| HFpEF_BBJ | GCST90274765 | CCL19 | Simple_mode | 3 | 0.0509444533241107 | 0.0697636085559572 | 0.465241080112024 | 1.05226444186793 | 0.918-1.206 | 1.63173150583612 | 2 | 0.442256276909488 | 0.0448270737659988 | 0.373729175339608 | 99.6143469392923 | 181.950528382943 | 74.162491349481 | 0.942265745915417 |
| HFpEF_BBJ | GCST90274765 | CCL19 | Weighted_median | 3 | 0.0367871585464581 | 0.0478377353502576 | 0.44189405433728 | 1.03747218025012 | 0.945-1.139 | 1.63173150583612 | 2 | 0.442256276909488 | 0.0448270737659988 | 0.373729175339608 | 99.6143469392923 | 181.950528382943 | 74.162491349481 | 0.942265745915417 |
| HFpEF_BBJ | GCST90274765 | CCL19 | Weighted_mode | 3 | 0.0348809357457569 | 0.0455122250678401 | 0.443433543379048 | 1.03549641085165 | 0.947-1.132 | 1.63173150583612 | 2 | 0.442256276909488 | 0.0448270737659988 | 0.373729175339608 | 99.6143469392923 | 181.950528382943 | 74.162491349481 | 0.942265745915417 |
| HFpEF_BBJ | GCST90274821 | CCL2 | Egger | 4 | -0.117951635062619 | 0.111822916689866 | 0.291513439777144 | 0.888739035382974 | 0.714-1.107 | 1.58625793066266 | 3 | 0.662509740401625 | 0.001241441113993 | 0.953823025043319 | 97.446952803484 | 135.007918059032 | 33.3728402366864 | 0.554180727067253 |
| HFpEF_BBJ | GCST90274821 | CCL2 | IVW_FE | 4 | -0.112424507601536 | 0.0582567775106963 | 0.0536303929419922 | 0.893664809461926 | 0.797-1.002 | 1.58625793066266 | 3 | 0.662509740401625 | 0.001241441113993 | 0.953823025043319 | 97.446952803484 | 135.007918059032 | 33.3728402366864 | 0.554180727067253 |
| HFpEF_BBJ | GCST90274821 | CCL2 | IVW_RE | 4 | -0.112424507601536 | 0.0582567775106963 | 0.0536303929419922 | 0.893664809461926 | 0.797-1.002 | 1.58625793066266 | 3 | 0.662509740401625 | 0.001241441113993 | 0.953823025043319 | 97.446952803484 | 135.007918059032 | 33.3728402366864 | 0.554180727067253 |
| HFpEF_BBJ | GCST90274821 | CCL2 | Simple_mode | 4 | -0.0231306984180653 | 0.102657255870769 | 0.8217306031565 | 0.977134765459086 | 0.799-1.195 | 1.58625793066266 | 3 | 0.662509740401625 | 0.001241441113993 | 0.953823025043319 | 97.446952803484 | 135.007918059032 | 33.3728402366864 | 0.554180727067253 |
| HFpEF_BBJ | GCST90274821 | CCL2 | Weighted_median | 4 | -0.103449883032383 | 0.0623302889773688 | 0.096973842843364 | 0.901721213142282 | 0.798-1.019 | 1.58625793066266 | 3 | 0.662509740401625 | 0.001241441113993 | 0.953823025043319 | 97.446952803484 | 135.007918059032 | 33.3728402366864 | 0.554180727067253 |
| HFpEF_BBJ | GCST90274821 | CCL2 | Weighted_mode | 4 | -0.118991910535656 | 0.0608439028735232 | 0.0505014933604689 | 0.887814982680548 | 0.788-1.000 | 1.58625793066266 | 3 | 0.662509740401625 | 0.001241441113993 | 0.953823025043319 | 97.446952803484 | 135.007918059032 | 33.3728402366864 | 0.554180727067253 |
| HFpEF_BBJ | GCST90274767 | CCL23 | Egger | 3 | -0.0263633890680088 | 0.157373589386937 | 0.86696008539396 | 0.973981091212077 | 0.715-1.326 | 2.8224860064616 | 2 | 0.243840000793225 | 0.0038961804050349 | 0.951421299853516 | 97.8351637864728 | 383.69513350851 | 29.7904682622269 | 0.942265745915417 |
| HFpEF_BBJ | GCST90274767 | CCL23 | IVW_FE | 3 | -0.0173480819911205 | 0.0319361266766811 | 0.586983958557644 | 0.982801529576066 | 0.923-1.046 | 2.8224860064616 | 2 | 0.243840000793225 | 0.0038961804050349 | 0.951421299853516 | 97.8351637864728 | 383.69513350851 | 29.7904682622269 | 0.942265745915417 |
| HFpEF_BBJ | GCST90274767 | CCL23 | IVW_RE | 3 | -0.0173480819911205 | 0.0379387609568294 | 0.647480309407566 | 0.982801529576066 | 0.912-1.059 | 2.8224860064616 | 2 | 0.243840000793225 | 0.0038961804050349 | 0.951421299853516 | 97.8351637864728 | 383.69513350851 | 29.7904682622269 | 0.942265745915417 |
| HFpEF_BBJ | GCST90274767 | CCL23 | Simple_mode | 3 | -0.0087812759558273 | 0.0558123733097334 | 0.874980326577286 | 0.991257166839984 | 0.889-1.106 | 2.8224860064616 | 2 | 0.243840000793225 | 0.0038961804050349 | 0.951421299853516 | 97.8351637864728 | 383.69513350851 | 29.7904682622269 | 0.942265745915417 |
| HFpEF_BBJ | GCST90274767 | CCL23 | Weighted_median | 3 | -0.016872566117023 | 0.0341007558531883 | 0.620751404483351 | 0.983268978435335 | 0.920-1.051 | 2.8224860064616 | 2 | 0.243840000793225 | 0.0038961804050349 | 0.951421299853516 | 97.8351637864728 | 383.69513350851 | 29.7904682622269 | 0.942265745915417 |
| HFpEF_BBJ | GCST90274767 | CCL23 | Weighted_mode | 3 | -0.0153038246917454 | 0.0343182845915041 | 0.655642084746124 | 0.984812683734641 | 0.921-1.053 | 2.8224860064616 | 2 | 0.243840000793225 | 0.0038961804050349 | 0.951421299853516 | 97.8351637864728 | 383.69513350851 | 29.7904682622269 | 0.942265745915417 |
| HFpEF_BBJ | GCST90274768 | CCL25 | Egger | 4 | 0.052845938107704 | 0.0972516788652639 | 0.586858843842235 | 1.05426721020577 | 0.871-1.276 | 10.9524949693111 | 3 | 0.0119855463216811 | -0.0270296663608603 | 0.476728335964635 | 99.8952399433557 | 778.881661853397 | 61.9022234989946 | 0.995019760679825 |
| HFpEF_BBJ | GCST90274768 | CCL25 | IVW_FE | 4 | -0.0012177568609723 | 0.029040202025722 | 0.966551723109511 | 0.99878298430403 | 0.944-1.057 | 10.9524949693111 | 3 | 0.0119855463216811 | -0.0270296663608603 | 0.476728335964635 | 99.8952399433557 | 778.881661853397 | 61.9022234989946 | 0.995019760679825 |
| HFpEF_BBJ | GCST90274768 | CCL25 | IVW_RE | 4 | -0.0012177568609723 | 0.0554875484372968 | 0.98249064098357 | 0.99878298430403 | 0.896-1.114 | 10.9524949693111 | 3 | 0.0119855463216811 | -0.0270296663608603 | 0.476728335964635 | 99.8952399433557 | 778.881661853397 | 61.9022234989946 | 0.995019760679825 |
| HFpEF_BBJ | GCST90274768 | CCL25 | Simple_mode | 4 | 0.0420662482876028 | 0.0786414818046094 | 0.592710921286247 | 1.04296357101273 | 0.894-1.217 | 10.9524949693111 | 3 | 0.0119855463216811 | -0.0270296663608603 | 0.476728335964635 | 99.8952399433557 | 778.881661853397 | 61.9022234989946 | 0.995019760679825 |
| HFpEF_BBJ | GCST90274768 | CCL25 | Weighted_median | 4 | 0.0317581952270938 | 0.0329987651080199 | 0.335845918592383 | 1.03226786782721 | 0.968-1.101 | 10.9524949693111 | 3 | 0.0119855463216811 | -0.0270296663608603 | 0.476728335964635 | 99.8952399433557 | 778.881661853397 | 61.9022234989946 | 0.995019760679825 |
| HFpEF_BBJ | GCST90274768 | CCL25 | Weighted_mode | 4 | 0.0343261642202989 | 0.034424679734908 | 0.318697418639396 | 1.03492210624685 | 0.967-1.107 | 10.9524949693111 | 3 | 0.0119855463216811 | -0.0270296663608603 | 0.476728335964635 | 99.8952399433557 | 778.881661853397 | 61.9022234989946 | 0.995019760679825 |
| HFpEF_BBJ | GCST90274825 | CCL3 | Egger | 5 | 0.121566588425818 | 0.0771237298374258 | 0.114967275854856 | 1.12926455937096 | 0.971-1.314 | 2.18871712337419 | 4 | 0.701095455322686 | -0.0271209929355529 | 0.154107007627052 | 99.5042226519414 | 227.057043210629 | 29.7226886145405 | 0.942265745915417 |
| HFpEF_BBJ | GCST90274825 | CCL3 | IVW_FE | 5 | 0.0290482191658499 | 0.0416391528608323 | 0.485416172356516 | 1.02947423366715 | 0.949-1.117 | 2.18871712337419 | 4 | 0.701095455322686 | -0.0271209929355529 | 0.154107007627052 | 99.5042226519414 | 227.057043210629 | 29.7226886145405 | 0.942265745915417 |
| HFpEF_BBJ | GCST90274825 | CCL3 | IVW_RE | 5 | 0.0290482191658499 | 0.0416391528608323 | 0.485416172356516 | 1.02947423366715 | 0.949-1.117 | 2.18871712337419 | 4 | 0.701095455322686 | -0.0271209929355529 | 0.154107007627052 | 99.5042226519414 | 227.057043210629 | 29.7226886145405 | 0.942265745915417 |
| HFpEF_BBJ | GCST90274825 | CCL3 | Simple_mode | 5 | -0.0717215314243298 | 0.100581343061929 | 0.475802484615002 | 0.93079005550662 | 0.764-1.134 | 2.18871712337419 | 4 | 0.701095455322686 | -0.0271209929355529 | 0.154107007627052 | 99.5042226519414 | 227.057043210629 | 29.7226886145405 | 0.942265745915417 |
| HFpEF_BBJ | GCST90274825 | CCL3 | Weighted_median | 5 | 0.0318843365541905 | 0.0439295623461284 | 0.467957755272011 | 1.03239808767886 | 0.947-1.125 | 2.18871712337419 | 4 | 0.701095455322686 | -0.0271209929355529 | 0.154107007627052 | 99.5042226519414 | 227.057043210629 | 29.7226886145405 | 0.942265745915417 |
| HFpEF_BBJ | GCST90274825 | CCL3 | Weighted_mode | 5 | 0.0605264553414991 | 0.0456803883940207 | 0.185171581735088 | 1.06239570323969 | 0.971-1.162 | 2.18871712337419 | 4 | 0.701095455322686 | -0.0271209929355529 | 0.154107007627052 | 99.5042226519414 | 227.057043210629 | 29.7226886145405 | 0.942265745915417 |
| HFpEF_BBJ | GCST90274823 | CCL7 | Egger | 4 | -2.17975018970774 | 4.74511883716876 | 0.645970765078495 | 0.113069773105739 | 0.000-1237.295 | 0.596697972824361 | 3 | 0.897187879318028 | 0.20296037587561 | 0.648194523860989 | 97.8452393322045 | 40.4523528974745 | 31.0852969632658 | 0.995019760679825 |
| HFpEF_BBJ | GCST90274823 | CCL7 | IVW_FE | 4 | -0.0155426593708935 | 0.133457944273867 | 0.907287111726141 | 0.984577504398909 | 0.758-1.279 | 0.596697972824361 | 3 | 0.897187879318028 | 0.20296037587561 | 0.648194523860989 | 97.8452393322045 | 40.4523528974745 | 31.0852969632658 | 0.995019760679825 |
| HFpEF_BBJ | GCST90274823 | CCL7 | IVW_RE | 4 | -0.0155426593708935 | 0.133457944273867 | 0.907287111726141 | 0.984577504398909 | 0.758-1.279 | 0.596697972824361 | 3 | 0.897187879318028 | 0.20296037587561 | 0.648194523860989 | 97.8452393322045 | 40.4523528974745 | 31.0852969632658 | 0.995019760679825 |
| HFpEF_BBJ | GCST90274823 | CCL7 | Simple_mode | 4 | -0.0964596347734689 | 0.191224817252898 | 0.613958872754666 | 0.908046550364702 | 0.624-1.321 | 0.596697972824361 | 3 | 0.897187879318028 | 0.20296037587561 | 0.648194523860989 | 97.8452393322045 | 40.4523528974745 | 31.0852969632658 | 0.995019760679825 |
| HFpEF_BBJ | GCST90274823 | CCL7 | Weighted_median | 4 | -0.0108609246282381 | 0.155949577791835 | 0.944477156726778 | 0.989197842266959 | 0.729-1.343 | 0.596697972824361 | 3 | 0.897187879318028 | 0.20296037587561 | 0.648194523860989 | 97.8452393322045 | 40.4523528974745 | 31.0852969632658 | 0.995019760679825 |
| HFpEF_BBJ | GCST90274823 | CCL7 | Weighted_mode | 4 | -0.0831224146099754 | 0.189433422485304 | 0.660810175427261 | 0.920238489689002 | 0.635-1.334 | 0.596697972824361 | 3 | 0.897187879318028 | 0.20296037587561 | 0.648194523860989 | 97.8452393322045 | 40.4523528974745 | 31.0852969632658 | 0.995019760679825 |
| HFpEF_BBJ | GCST90274771 | CD244 | Egger | 4 | -0.111533637295781 | 0.149658195225632 | 0.45611709870769 | 0.8944613036378 | 0.667-1.199 | 1.37984433860221 | 3 | 0.71026605682733 | 0.0157021672675107 | 0.412920176538993 | 98.9372700199171 | 104.913175143737 | 31.2179390274628 | 0.995019760679825 |
| HFpEF_BBJ | GCST90274771 | CD244 | IVW_FE | 4 | -0.0048663364209436 | 0.0736557352185454 | 0.947323154514472 | 0.995145485010676 | 0.861-1.150 | 1.37984433860221 | 3 | 0.71026605682733 | 0.0157021672675107 | 0.412920176538993 | 98.9372700199171 | 104.913175143737 | 31.2179390274628 | 0.995019760679825 |
| HFpEF_BBJ | GCST90274771 | CD244 | IVW_RE | 4 | -0.0048663364209436 | 0.0736557352185454 | 0.947323154514472 | 0.995145485010676 | 0.861-1.150 | 1.37984433860221 | 3 | 0.71026605682733 | 0.0157021672675107 | 0.412920176538993 | 98.9372700199171 | 104.913175143737 | 31.2179390274628 | 0.995019760679825 |
| HFpEF_BBJ | GCST90274771 | CD244 | Simple_mode | 4 | -0.0211850104572606 | 0.130645796482844 | 0.871182943666832 | 0.979037815578812 | 0.758-1.265 | 1.37984433860221 | 3 | 0.71026605682733 | 0.0157021672675107 | 0.412920176538993 | 98.9372700199171 | 104.913175143737 | 31.2179390274628 | 0.995019760679825 |
| HFpEF_BBJ | GCST90274771 | CD244 | Weighted_median | 4 | -0.0248026682767487 | 0.078702016700117 | 0.752650393458465 | 0.975502390604417 | 0.836-1.138 | 1.37984433860221 | 3 | 0.71026605682733 | 0.0157021672675107 | 0.412920176538993 | 98.9372700199171 | 104.913175143737 | 31.2179390274628 | 0.995019760679825 |
| HFpEF_BBJ | GCST90274771 | CD244 | Weighted_mode | 4 | -0.0342763796295211 | 0.0820218053770655 | 0.676024982420771 | 0.966304400875869 | 0.823-1.135 | 1.37984433860221 | 3 | 0.71026605682733 | 0.0157021672675107 | 0.412920176538993 | 98.9372700199171 | 104.913175143737 | 31.2179390274628 | 0.995019760679825 |
| HFpEF_BBJ | GCST90274773 | CD5 | Egger | 3 | -5.46038214247898 | 3.81472825445594 | 0.152317101206863 | 0.0042519305910182 | 0.000-7.512 | 5.13333774858405 | 2 | 0.0767909200531985 | 0.595074390881571 | 0.141359733047632 | 98.2414559653198 | 52.4452010835258 | 34.7742516069789 | 0.942265745915417 |
| HFpEF_BBJ | GCST90274773 | CD5 | IVW_FE | 3 | 0.142556423935377 | 0.155388829717407 | 0.358923932064394 | 1.15321814822795 | 0.850-1.564 | 5.13333774858405 | 2 | 0.0767909200531985 | 0.595074390881571 | 0.141359733047632 | 98.2414559653198 | 52.4452010835258 | 34.7742516069789 | 0.942265745915417 |
| HFpEF_BBJ | GCST90274773 | CD5 | IVW_RE | 3 | 0.142556423935377 | 0.248945750851587 | 0.566888118965751 | 1.15321814822795 | 0.708-1.879 | 5.13333774858405 | 2 | 0.0767909200531985 | 0.595074390881571 | 0.141359733047632 | 98.2414559653198 | 52.4452010835258 | 34.7742516069789 | 0.942265745915417 |
| HFpEF_BBJ | GCST90274773 | CD5 | Simple_mode | 3 | 0.176037388654867 | 0.47591134415426 | 0.7114604734112 | 1.19248264313917 | 0.469-3.031 | 5.13333774858405 | 2 | 0.0767909200531985 | 0.595074390881571 | 0.141359733047632 | 98.2414559653198 | 52.4452010835258 | 34.7742516069789 | 0.942265745915417 |
| HFpEF_BBJ | GCST90274773 | CD5 | Weighted_median | 3 | 0.052619739379116 | 0.175384790311517 | 0.764158444383919 | 1.05402876327244 | 0.747-1.486 | 5.13333774858405 | 2 | 0.0767909200531985 | 0.595074390881571 | 0.141359733047632 | 98.2414559653198 | 52.4452010835258 | 34.7742516069789 | 0.942265745915417 |
| HFpEF_BBJ | GCST90274773 | CD5 | Weighted_mode | 3 | -0.0437888158449828 | 0.184607680204506 | 0.812502165364392 | 0.957156072326922 | 0.667-1.374 | 5.13333774858405 | 2 | 0.0767909200531985 | 0.595074390881571 | 0.141359733047632 | 98.2414559653198 | 52.4452010835258 | 34.7742516069789 | 0.942265745915417 |
| HFpEF_BBJ | GCST90274775 | CDCP1 | Egger | 5 | 0.0908370338498089 | 0.32387785346754 | 0.779119278131129 | 1.09509052802852 | 0.580-2.066 | 13.0792461922874 | 4 | 0.010895004444763 | -0.0413600398995282 | 0.374847655625768 | 99.4361591084747 | 155.06966488374 | 49.4839476813318 | 0.942265745915417 |
| HFpEF_BBJ | GCST90274775 | CDCP1 | IVW_FE | 5 | -0.16035996619866 | 0.0846988198182842 | 0.0583184706268615 | 0.851837101207711 | 0.722-1.006 | 13.0792461922874 | 4 | 0.010895004444763 | -0.0413600398995282 | 0.374847655625768 | 99.4361591084747 | 155.06966488374 | 49.4839476813318 | 0.942265745915417 |
| HFpEF_BBJ | GCST90274775 | CDCP1 | IVW_RE | 5 | -0.16035996619866 | 0.153157659369806 | 0.295087843566502 | 0.851837101207711 | 0.631-1.150 | 13.0792461922874 | 4 | 0.010895004444763 | -0.0413600398995282 | 0.374847655625768 | 99.4361591084747 | 155.06966488374 | 49.4839476813318 | 0.942265745915417 |
| HFpEF_BBJ | GCST90274775 | CDCP1 | Simple_mode | 5 | 0.0692653417690968 | 0.166425216311588 | 0.677267323166276 | 1.0717205436488 | 0.773-1.485 | 13.0792461922874 | 4 | 0.010895004444763 | -0.0413600398995282 | 0.374847655625768 | 99.4361591084747 | 155.06966488374 | 49.4839476813318 | 0.942265745915417 |
| HFpEF_BBJ | GCST90274775 | CDCP1 | Weighted_median | 5 | -0.0811399520130776 | 0.106296833646419 | 0.445264427497319 | 0.922064637611926 | 0.749-1.136 | 13.0792461922874 | 4 | 0.010895004444763 | -0.0413600398995282 | 0.374847655625768 | 99.4361591084747 | 155.06966488374 | 49.4839476813318 | 0.942265745915417 |
| HFpEF_BBJ | GCST90274775 | CDCP1 | Weighted_mode | 5 | -0.0377100660163512 | 0.111596446987171 | 0.735427563299073 | 0.962992104556824 | 0.774-1.198 | 13.0792461922874 | 4 | 0.010895004444763 | -0.0413600398995282 | 0.374847655625768 | 99.4361591084747 | 155.06966488374 | 49.4839476813318 | 0.942265745915417 |
| HFpEF_BBJ | GCST90274777 | CST5 | Egger | 7 | -0.0736220430228165 | 0.0418619477021159 | 0.0786307686481333 | 0.929022758126906 | 0.856-1.008 | 3.9424996098159 | 6 | 0.684457707900922 | 0.0164354386061304 | 0.160193016187704 | 99.7393950679965 | 333.222311188968 | 29.8674959437534 | 0.942265745915417 |
| HFpEF_BBJ | GCST90274777 | CST5 | IVW_FE | 7 | -0.0323058261133658 | 0.0297819713450054 | 0.278034884841169 | 0.968210432762836 | 0.913-1.026 | 3.9424996098159 | 6 | 0.684457707900922 | 0.0164354386061304 | 0.160193016187704 | 99.7393950679965 | 333.222311188968 | 29.8674959437534 | 0.942265745915417 |
| HFpEF_BBJ | GCST90274777 | CST5 | IVW_RE | 7 | -0.0323058261133658 | 0.0297819713450054 | 0.278034884841169 | 0.968210432762836 | 0.913-1.026 | 3.9424996098159 | 6 | 0.684457707900922 | 0.0164354386061304 | 0.160193016187704 | 99.7393950679965 | 333.222311188968 | 29.8674959437534 | 0.942265745915417 |
| HFpEF_BBJ | GCST90274777 | CST5 | Simple_mode | 7 | -0.0195559320004702 | 0.0778406750750574 | 0.801636100835104 | 0.980634044830879 | 0.842-1.142 | 3.9424996098159 | 6 | 0.684457707900922 | 0.0164354386061304 | 0.160193016187704 | 99.7393950679965 | 333.222311188968 | 29.8674959437534 | 0.942265745915417 |
| HFpEF_BBJ | GCST90274777 | CST5 | Weighted_median | 7 | -0.0392296771985752 | 0.0309230420691197 | 0.204575617113994 | 0.961529842302772 | 0.905-1.022 | 3.9424996098159 | 6 | 0.684457707900922 | 0.0164354386061304 | 0.160193016187704 | 99.7393950679965 | 333.222311188968 | 29.8674959437534 | 0.942265745915417 |
| HFpEF_BBJ | GCST90274777 | CST5 | Weighted_mode | 7 | -0.0410234596690545 | 0.0311452737315051 | 0.187783374718804 | 0.959806612938183 | 0.903-1.020 | 3.9424996098159 | 6 | 0.684457707900922 | 0.0164354386061304 | 0.160193016187704 | 99.7393950679965 | 333.222311188968 | 29.8674959437534 | 0.942265745915417 |
| HFpEF_BBJ | GCST90274778 | CX3CL1 | Egger | 3 | 1.41990069000683 | 1.22042929782133 | 0.244649557181291 | 4.13670960324916 | 0.378-45.238 | 3.42853706126533 | 2 | 0.18009540681835 | -0.22968804568256 | 0.104165880268744 | 98.1931579901743 | 38.7440487403356 | 31.3185322359396 | 0.122558972046577 |
| HFpEF_BBJ | GCST90274778 | CX3CL1 | IVW_FE | 3 | -0.549127007625174 | 0.14553332175138 | 0.0001611639766981 | 0.577453703080847 | 0.434-0.768 | 3.42853706126533 | 2 | 0.18009540681835 | -0.22968804568256 | 0.104165880268744 | 98.1931579901743 | 38.7440487403356 | 31.3185322359396 | 0.122558972046577 |
| HFpEF_BBJ | GCST90274778 | CX3CL1 | IVW_RE | 3 | -0.549127007625174 | 0.190546891580814 | 0.0039535152273089 | 0.577453703080847 | 0.397-0.839 | 3.42853706126533 | 2 | 0.18009540681835 | -0.22968804568256 | 0.104165880268744 | 98.1931579901743 | 38.7440487403356 | 31.3185322359396 | 0.122558972046577 |
| HFpEF_BBJ | GCST90274778 | CX3CL1 | Simple_mode | 3 | -0.384471345219029 | 0.206045551409561 | 0.0620479208018281 | 0.680810454788159 | 0.455-1.020 | 3.42853706126533 | 2 | 0.18009540681835 | -0.22968804568256 | 0.104165880268744 | 98.1931579901743 | 38.7440487403356 | 31.3185322359396 | 0.122558972046577 |
| HFpEF_BBJ | GCST90274778 | CX3CL1 | Weighted_median | 3 | -0.493281014675514 | 0.175794358838219 | 0.0050158882559508 | 0.610619651870206 | 0.433-0.862 | 3.42853706126533 | 2 | 0.18009540681835 | -0.22968804568256 | 0.104165880268744 | 98.1931579901743 | 38.7440487403356 | 31.3185322359396 | 0.122558972046577 |
| HFpEF_BBJ | GCST90274778 | CX3CL1 | Weighted_mode | 3 | -0.479152074912263 | 0.168061047198868 | 0.0043573790623326 | 0.619308296276314 | 0.446-0.861 | 3.42853706126533 | 2 | 0.18009540681835 | -0.22968804568256 | 0.104165880268744 | 98.1931579901743 | 38.7440487403356 | 31.3185322359396 | 0.122558972046577 |
| HFpEF_BBJ | GCST90274782 | CXCL5 | Egger | 5 | -0.0561010298415927 | 0.140985880844795 | 0.690689532693449 | 0.945443613046688 | 0.717-1.246 | 1.85309622567015 | 4 | 0.762755111618772 | 0.0064905862938655 | 0.758981844969504 | 99.6339965529957 | 229.520295385469 | 31.4254355586339 | 0.977874545368908 |

| outcome | gcst | gene | method | n_iv | beta | se | p | OR | OR_95CI | Q | Q_df | Q_p | egger_intercept | egger_intercept_p | I2_GX | mean_F | min_F | FDR |
|---|---|---|---|---|---|---|---|---|---|---|---|---|---|---|---|---|---|---|
| HFpEF_BBJ | GCST90274782 | CXCL5 | IVW_FE | 5 | -0.0181674520618683 | 0.0677591703711863 | 0.788608504329765 | 0.98199658123757 | 0.860-1.121 | 1.85309622567015 | 4 | 0.762755111618772 | 0.0064905862938655 | 0.758981844969504 | 99.6339965529957 | 229.520295385469 | 31.4254355586339 | 0.977874545368908 |
| HFpEF_BBJ | GCST90274782 | CXCL5 | IVW_RE | 5 | -0.0181674520618683 | 0.0677591703711863 | 0.788608504329765 | 0.98199658123757 | 0.860-1.121 | 1.85309622567015 | 4 | 0.762755111618772 | 0.0064905862938655 | 0.758981844969504 | 99.6339965529957 | 229.520295385469 | 31.4254355586339 | 0.977874545368908 |
| HFpEF_BBJ | GCST90274782 | CXCL5 | Simple_mode | 5 | -0.0409540004683024 | 0.0995097202118495 | 0.680663575730154 | 0.95987328265378 | 0.790-1.167 | 1.85309622567015 | 4 | 0.762755111618772 | 0.0064905862938655 | 0.758981844969504 | 99.6339965529957 | 229.520295385469 | 31.4254355586339 | 0.977874545368908 |
| HFpEF_BBJ | GCST90274782 | CXCL5 | Weighted_median | 5 | -0.0314379527267105 | 0.0784743404821542 | 0.688704024242106 | 0.96905108156571 | 0.831-1.130 | 1.85309622567015 | 4 | 0.762755111618772 | 0.0064905862938655 | 0.758981844969504 | 99.6339965529957 | 229.520295385469 | 31.4254355586339 | 0.977874545368908 |
| HFpEF_BBJ | GCST90274782 | CXCL5 | Weighted_mode | 5 | -0.0336305018427108 | 0.0809626317145889 | 0.677861540551068 | 0.966928717017952 | 0.825-1.133 | 1.85309622567015 | 4 | 0.762755111618772 | 0.0064905862938655 | 0.758981844969504 | 99.6339965529957 | 229.520295385469 | 31.4254355586339 | 0.977874545368908 |
| HFpEF_BBJ | GCST90274785 | DNER | Egger | 3 | -0.421684578199331 | 0.244932145073279 | 0.0851350485359985 | 0.655940904828126 | 0.406-1.060 | 3.11260936552998 | 2 | 0.210914027158126 | 0.0627311541581604 | 0.0986756841564032 | 95.567703416333 | 158.429574271101 | 75.4076996128278 | 0.942265745915417 |
| HFpEF_BBJ | GCST90274785 | DNER | IVW_FE | 3 | -0.0390421170259798 | 0.0793550081379269 | 0.622724216275221 | 0.961710203919749 | 0.823-1.124 | 3.11260936552998 | 2 | 0.210914027158126 | 0.0627311541581604 | 0.0986756841564032 | 95.567703416333 | 158.429574271101 | 75.4076996128278 | 0.942265745915417 |
| HFpEF_BBJ | GCST90274785 | DNER | IVW_RE | 3 | -0.0390421170259798 | 0.0989969130739306 | 0.693302636720738 | 0.961710203919749 | 0.792-1.168 | 3.11260936552998 | 2 | 0.210914027158126 | 0.0627311541581604 | 0.0986756841564032 | 95.567703416333 | 158.429574271101 | 75.4076996128278 | 0.942265745915417 |
| HFpEF_BBJ | GCST90274785 | DNER | Simple_mode | 3 | -0.09134164480361 | 0.142626285451603 | 0.521895395560791 | 0.912705836420914 | 0.690-1.207 | 3.11260936552998 | 2 | 0.210914027158126 | 0.0627311541581604 | 0.0986756841564032 | 95.567703416333 | 158.429574271101 | 75.4076996128278 | 0.942265745915417 |
| HFpEF_BBJ | GCST90274785 | DNER | Weighted_median | 3 | -0.0951706981210971 | 0.0881423133951823 | 0.280258397437405 | 0.909217719464773 | 0.765-1.081 | 3.11260936552998 | 2 | 0.210914027158126 | 0.0627311541581604 | 0.0986756841564032 | 95.567703416333 | 158.429574271101 | 75.4076996128278 | 0.942265745915417 |
| HFpEF_BBJ | GCST90274785 | DNER | Weighted_mode | 3 | -0.1101944084965 | 0.0873922036922017 | 0.207338368364102 | 0.89565999445695 | 0.755-1.063 | 3.11260936552998 | 2 | 0.210914027158126 | 0.0627311541581604 | 0.0986756841564032 | 95.567703416333 | 158.429574271101 | 75.4076996128278 | 0.942265745915417 |
| HFpEF_BBJ | GCST90274788 | FGF21 | Egger | 4 | 0.28474860258157 | 0.298969298174605 | 0.340876790793057 | 1.32942777139788 | 0.740-2.389 | 2.9296083191535 | 3 | 0.402606004744444 | -0.0467698267603103 | 0.234800907427257 | 99.1333471065065 | 98.5815987359693 | 30.5124716553288 | 0.942265745915417 |
| HFpEF_BBJ | GCST90274788 | FGF21 | IVW_FE | 4 | -0.0588023109054469 | 0.0759388759914024 | 0.438731299174582 | 0.942893150426889 | 0.812-1.094 | 2.9296083191535 | 3 | 0.402606004744444 | -0.0467698267603103 | 0.234800907427257 | 99.1333471065065 | 98.5815987359693 | 30.5124716553288 | 0.942265745915417 |
| HFpEF_BBJ | GCST90274788 | FGF21 | IVW_RE | 4 | -0.0588023109054469 | 0.0759388759914024 | 0.438731299174582 | 0.942893150426889 | 0.812-1.094 | 2.9296083191535 | 3 | 0.402606004744444 | -0.0467698267603103 | 0.234800907427257 | 99.1333471065065 | 98.5815987359693 | 30.5124716553288 | 0.942265745915417 |
| HFpEF_BBJ | GCST90274788 | FGF21 | Simple_mode | 4 | 0.0417374401858764 | 0.145806527890139 | 0.774684961560061 | 1.04262069251448 | 0.783-1.388 | 2.9296083191535 | 3 | 0.402606004744444 | -0.0467698267603103 | 0.234800907427257 | 99.1333471065065 | 98.5815987359693 | 30.5124716553288 | 0.942265745915417 |
| HFpEF_BBJ | GCST90274788 | FGF21 | Weighted_median | 4 | 0.0234772199361774 | 0.0927945849977414 | 0.800266631528548 | 1.02375497927723 | 0.854-1.228 | 2.9296083191535 | 3 | 0.402606004744444 | -0.0467698267603103 | 0.234800907427257 | 99.1333471065065 | 98.5815987359693 | 30.5124716553288 | 0.942265745915417 |
| HFpEF_BBJ | GCST90274788 | FGF21 | Weighted_mode | 4 | 0.0469336160323737 | 0.132033990761322 | 0.722240390148504 | 1.04805243289153 | 0.809-1.358 | 2.9296083191535 | 3 | 0.402606004744444 | -0.0467698267603103 | 0.234800907427257 | 99.1333471065065 | 98.5815987359693 | 30.5124716553288 | 0.942265745915417 |
| HFpEF_BBJ | GCST90274790 | FGF5 | Egger | 3 | 0.150574533693786 | 0.121628795464897 | 0.215721899148829 | 1.16250194743838 | 0.916-1.475 | 4.11912316426914 | 2 | 0.127509860243011 | -0.0186828824103294 | 0.644513787440866 | 99.3311299667387 | 598.027828072021 | 33.1336513129144 | 0.482793594918693 |
| HFpEF_BBJ | GCST90274790 | FGF5 | IVW_FE | 3 | 0.101956397789944 | 0.0329643196706515 | 0.0019818957018704 | 1.10733518841382 | 1.038-1.181 | 4.11912316426914 | 2 | 0.127509860243011 | -0.0186828824103294 | 0.644513787440866 | 99.3311299667387 | 598.027828072021 | 33.1336513129144 | 0.482793594918693 |
| HFpEF_BBJ | GCST90274790 | FGF5 | IVW_RE | 3 | 0.101956397789944 | 0.0473076644931467 | 0.0311479738657221 | 1.10733518841382 | 1.009-1.215 | 4.11912316426914 | 2 | 0.127509860243011 | -0.0186828824103294 | 0.644513787440866 | 99.3311299667387 | 598.027828072021 | 33.1336513129144 | 0.482793594918693 |
| HFpEF_BBJ | GCST90274790 | FGF5 | Simple_mode | 3 | 0.143679054501776 | 0.0528881692535846 | 0.0065944762177262 | 1.15451351314295 | 1.041-1.281 | 4.11912316426914 | 2 | 0.127509860243011 | -0.0186828824103294 | 0.644513787440866 | 99.3311299667387 | 598.027828072021 | 33.1336513129144 | 0.482793594918693 |
| HFpEF_BBJ | GCST90274790 | FGF5 | Weighted_median | 3 | 0.116031997741566 | 0.0350749702792927 | 0.0009392659055049 | 1.12303180603985 | 1.048-1.203 | 4.11912316426914 | 2 | 0.127509860243011 | -0.0186828824103294 | 0.644513787440866 | 99.3311299667387 | 598.027828072021 | 33.1336513129144 | 0.482793594918693 |
| HFpEF_BBJ | GCST90274790 | FGF5 | Weighted_mode | 3 | 0.119130435809136 | 0.0354597845359536 | 0.000780574386114 | 1.1265168468422 | 1.051-1.208 | 4.11912316426914 | 2 | 0.127509860243011 | -0.0186828824103294 | 0.644513787440866 | 99.3311299667387 | 598.027828072021 | 33.1336513129144 | 0.482793594918693 |
| HFpEF_BBJ | GCST90274791 | FLT3LG | Egger | 5 | 0.106432709890734 | 0.476380710025311 | 0.823209078314387 | 1.11230307693181 | 0.437-2.830 | 2.18414335454196 | 4 | 0.701933317280234 | -0.0140958677223496 | 0.74919767986969 | 98.3671644616241 | 56.4670890623841 | 31.5861426596959 | 0.942265745915417 |
| HFpEF_BBJ | GCST90274791 | FLT3LG | IVW_FE | 5 | -0.0427985899716838 | 0.0951130755067417 | 0.652727831573343 | 0.958104342457849 | 0.795-1.154 | 2.18414335454196 | 4 | 0.701933317280234 | -0.0140958677223496 | 0.74919767986969 | 98.3671644616241 | 56.4670890623841 | 31.5861426596959 | 0.942265745915417 |
| HFpEF_BBJ | GCST90274791 | FLT3LG | IVW_RE | 5 | -0.0427985899716838 | 0.0951130755067417 | 0.652727831573343 | 0.958104342457849 | 0.795-1.154 | 2.18414335454196 | 4 | 0.701933317280234 | -0.0140958677223496 | 0.74919767986969 | 98.3671644616241 | 56.4670890623841 | 31.5861426596959 | 0.942265745915417 |
| HFpEF_BBJ | GCST90274791 | FLT3LG | Simple_mode | 5 | -0.0439044042633258 | 0.164396382392879 | 0.789419656484119 | 0.957045442564297 | 0.693-1.321 | 2.18414335454196 | 4 | 0.701933317280234 | -0.0140958677223496 | 0.74919767986969 | 98.3671644616241 | 56.4670890623841 | 31.5861426596959 | 0.942265745915417 |
| HFpEF_BBJ | GCST90274791 | FLT3LG | Weighted_median | 5 | -0.0259939640399228 | 0.115367783399934 | 0.821735094933327 | 0.974340970674201 | 0.777-1.222 | 2.18414335454196 | 4 | 0.701933317280234 | -0.0140958677223496 | 0.74919767986969 | 98.3671644616241 | 56.4670890623841 | 31.5861426596959 | 0.942265745915417 |
| HFpEF_BBJ | GCST90274791 | FLT3LG | Weighted_mode | 5 | -0.019361968073774 | 0.150372740417437 | 0.897547694085694 | 0.980824270908768 | 0.730-1.317 | 2.18414335454196 | 4 | 0.701933317280234 | -0.0140958677223496 | 0.74919767986969 | 98.3671644616241 | 56.4670890623841 | 31.5861426596959 | 0.942265745915417 |
| HFpEF_BBJ | GCST90274792 | GDNF | Egger | 3 | 0.633906174817268 | 0.435391145360734 | 0.145407434776563 | 1.88495919757571 | 0.803-4.425 | 2.48563571986637 | 2 | 0.288569921571394 | -0.0677333003313599 | 0.171778100074018 | 98.7522978842077 | 55.3499087627668 | 32.9520155325444 | 0.942265745915417 |
| HFpEF_BBJ | GCST90274792 | GDNF | IVW_FE | 3 | 0.0643909858056 | 0.125984374950993 | 0.609278969747094 | 1.06650930725422 | 0.833-1.365 | 2.48563571986637 | 2 | 0.288569921571394 | -0.0677333003313599 | 0.171778100074018 | 98.7522978842077 | 55.3499087627668 | 32.9520155325444 | 0.942265745915417 |
| HFpEF_BBJ | GCST90274792 | GDNF | IVW_RE | 3 | 0.0643909858056 | 0.14044957471296 | 0.646619570757191 | 1.06650930725422 | 0.810-1.404 | 2.48563571986637 | 2 | 0.288569921571394 | -0.0677333003313599 | 0.171778100074018 | 98.7522978842077 | 55.3499087627668 | 32.9520155325444 | 0.942265745915417 |
| HFpEF_BBJ | GCST90274792 | GDNF | Simple_mode | 3 | -0.105319778529436 | 0.212667156975043 | 0.62043571078163 | 0.900036664162343 | 0.593-1.365 | 2.48563571986637 | 2 | 0.288569921571394 | -0.0677333003313599 | 0.171778100074018 | 98.7522978842077 | 55.3499087627668 | 32.9520155325444 | 0.942265745915417 |
| HFpEF_BBJ | GCST90274792 | GDNF | Weighted_median | 3 | -0.0167977976008477 | 0.152919051064984 | 0.912530204579367 | 0.983342498746322 | 0.729-1.327 | 2.48563571986637 | 2 | 0.288569921571394 | -0.0677333003313599 | 0.171778100074018 | 98.7522978842077 | 55.3499087627668 | 32.9520155325444 | 0.942265745915417 |
| HFpEF_BBJ | GCST90274792 | GDNF | Weighted_mode | 3 | -0.106529614008312 | 0.234291893055662 | 0.649334016940648 | 0.898948426300875 | 0.568-1.423 | 2.48563571986637 | 2 | 0.288569921571394 | -0.0677333003313599 | 0.171778100074018 | 98.7522978842077 | 55.3499087627668 | 32.9520155325444 | 0.942265745915417 |
| HFpEF_BBJ | GCST90274798 | IL12B | Egger | 10 | 0.0048849928007094 | 0.0973475349235641 | 0.959978183789847 | 1.00489694383035 | 0.830-1.216 | 16.3767241890074 | 9 | 0.0594193550155184 | 0.0069106348027455 | 0.684591391948933 | 99.5914344946609 | 250.04036141717 | 31.6832529843894 | 0.942265745915417 |
| HFpEF_BBJ | GCST90274798 | IL12B | IVW_FE | 10 | 0.0351544033042835 | 0.0442295304837831 | 0.426719690009072 | 1.03577962425006 | 0.950-1.130 | 16.3767241890074 | 9 | 0.0594193550155184 | 0.0069106348027455 | 0.684591391948933 | 99.5914344946609 | 250.04036141717 | 31.6832529843894 | 0.942265745915417 |
| HFpEF_BBJ | GCST90274798 | IL12B | IVW_RE | 10 | 0.0351544033042835 | 0.0596629319862032 | 0.555715832546607 | 1.03577962425006 | 0.921-1.164 | 16.3767241890074 | 9 | 0.0594193550155184 | 0.0069106348027455 | 0.684591391948933 | 99.5914344946609 | 250.04036141717 | 31.6832529843894 | 0.942265745915417 |
| HFpEF_BBJ | GCST90274798 | IL12B | Simple_mode | 10 | -0.0083653325548564 | 0.0894268778932468 | 0.92547153197854 | 0.991669559477249 | 0.832-1.182 | 16.3767241890074 | 9 | 0.0594193550155184 | 0.0069106348027455 | 0.684591391948933 | 99.5914344946609 | 250.04036141717 | 31.6832529843894 | 0.942265745915417 |
| HFpEF_BBJ | GCST90274798 | IL12B | Weighted_median | 10 | 0.0327166298176351 | 0.0520717333048736 | 0.529807937506628 | 1.03325770332896 | 0.933-1.144 | 16.3767241890074 | 9 | 0.0594193550155184 | 0.0069106348027455 | 0.684591391948933 | 99.5914344946609 | 250.04036141717 | 31.6832529843894 | 0.942265745915417 |
| HFpEF_BBJ | GCST90274798 | IL12B | Weighted_mode | 10 | 0.0309358095546274 | 0.048270642287321 | 0.521599031282032 | 1.03141929449766 | 0.938-1.134 | 16.3767241890074 | 9 | 0.0594193550155184 | 0.0069106348027455 | 0.684591391948933 | 99.5914344946609 | 250.04036141717 | 31.6832529843894 | 0.942265745915417 |
| HFpEF_BBJ | GCST90274833 | KITLG | Egger | 9 | 0.132304629125911 | 0.142261369323761 | 0.352365422704428 | 1.14145598704928 | 0.864-1.509 | 7.64643939108413 | 8 | 0.468746048546871 | -0.0178832778356654 | 0.30004607840267 | 99.0625103005542 | 95.0472030673937 | 33.5829750067186 | 0.995019760679825 |
| HFpEF_BBJ | GCST90274833 | KITLG | IVW_FE | 9 | 0.0003966039718549 | 0.0635395431331083 | 0.995019760679825 | 1.00039668262961 | 0.883-1.133 | 7.64643939108413 | 8 | 0.468746048546871 | -0.0178832778356654 | 0.30004607840267 | 99.0625103005542 | 95.0472030673937 | 33.5829750067186 | 0.995019760679825 |
| HFpEF_BBJ | GCST90274833 | KITLG | IVW_RE | 9 | 0.0003966039718549 | 0.0635395431331083 | 0.995019760679825 | 1.00039668262961 | 0.883-1.133 | 7.64643939108413 | 8 | 0.468746048546871 | -0.0178832778356654 | 0.30004607840267 | 99.0625103005542 | 95.0472030673937 | 33.5829750067186 | 0.995019760679825 |
| HFpEF_BBJ | GCST90274833 | KITLG | Simple_mode | 9 | -0.01778394264992 | 0.139494596684596 | 0.89855385537084 | 0.982373258393976 | 0.747-1.291 | 7.64643939108413 | 8 | 0.468746048546871 | -0.0178832778356654 | 0.30004607840267 | 99.0625103005542 | 95.0472030673937 | 33.5829750067186 | 0.995019760679825 |
| HFpEF_BBJ | GCST90274833 | KITLG | Weighted_median | 9 | 0.0542508963834663 | 0.083981303589955 | 0.518287265394831 | 1.05574945264819 | 0.896-1.245 | 7.64643939108413 | 8 | 0.468746048546871 | -0.0178832778356654 | 0.30004607840267 | 99.0625103005542 | 95.0472030673937 | 33.5829750067186 | 0.995019760679825 |
| HFpEF_BBJ | GCST90274833 | KITLG | Weighted_mode | 9 | 0.0895632699845467 | 0.094260404963532 | 0.342026628681049 | 1.09369652928582 | 0.909-1.316 | 7.64643939108413 | 8 | 0.468746048546871 | -0.0178832778356654 | 0.30004607840267 | 99.0625103005542 | 95.0472030673937 | 33.5829750067186 | 0.995019760679825 |
| HFpEF_BBJ | GCST90274840 | LTA | Egger | 3 | 0.0734892658605482 | 0.056242689831183 | 0.191333086071532 | 1.07625698391734 | 0.964-1.202 | 2.06168292952119 | 2 | 0.356706678148798 | -0.0293626263542184 | 0.165369135609348 | 99.9287631186659 | 1021.96297010951 | 86.617983819042 | 0.942265745915417 |
| HFpEF_BBJ | GCST90274840 | LTA | IVW_FE | 3 | 0.0219322075624468 | 0.0422135544863085 | 0.603374689818882 | 1.02217448642148 | 0.941-1.110 | 2.06168292952119 | 2 | 0.356706678148798 | -0.0293626263542184 | 0.165369135609348 | 99.9287631186659 | 1021.96297010951 | 86.617983819042 | 0.942265745915417 |
| HFpEF_BBJ | GCST90274840 | LTA | IVW_RE | 3 | 0.0219322075624468 | 0.0428595751814339 | 0.608845259603854 | 1.02217448642148 | 0.940-1.112 | 2.06168292952119 | 2 | 0.356706678148798 | -0.0293626263542184 | 0.165369135609348 | 99.9287631186659 | 1021.96297010951 | 86.617983819042 | 0.942265745915417 |
| HFpEF_BBJ | GCST90274840 | LTA | Simple_mode | 3 | -0.100410469504412 | 0.0890096497202367 | 0.259283934162125 | 0.904466086084839 | 0.760-1.077 | 2.06168292952119 | 2 | 0.356706678148798 | -0.0293626263542184 | 0.165369135609348 | 99.9287631186659 | 1021.96297010951 | 86.617983819042 | 0.942265745915417 |
| HFpEF_BBJ | GCST90274840 | LTA | Weighted_median | 3 | 0.0240882652610711 | 0.0433780751721435 | 0.578682855464874 | 1.02438073113306 | 0.941-1.115 | 2.06168292952119 | 2 | 0.356706678148798 | -0.0293626263542184 | 0.165369135609348 | 99.9287631186659 | 1021.96297010951 | 86.617983819042 | 0.942265745915417 |
| HFpEF_BBJ | GCST90274840 | LTA | Weighted_mode | 3 | 0.0419921834498366 | 0.0439164073369636 | 0.338979081673306 | 1.04288632694561 | 0.957-1.137 | 2.06168292952119 | 2 | 0.356706678148798 | -0.0293626263542184 | 0.165369135609348 | 99.9287631186659 | 1021.96297010951 | 86.617983819042 | 0.942265745915417 |
| HFpEF_BBJ | GCST90274826 | MMP1 | Egger | 5 | 0.630452017779428 | 0.377771614803415 | 0.095142987224804 | 1.87845948447468 | 0.896-3.939 | 5.47712336712178 | 4 | 0.241747684519374 | -0.0698667267461441 | 0.0645657844667049 | 98.1041044254409 | 42.6903188822782 | 31.2179390274628 | 0.942265745915417 |
| HFpEF_BBJ | GCST90274826 | MMP1 | IVW_FE | 5 | -0.0415218392823842 | 0.102598438390763 | 0.685696241790948 | 0.959328384069214 | 0.785-1.173 | 5.47712336712178 | 4 | 0.241747684519374 | -0.0698667267461441 | 0.0645657844667049 | 98.1041044254409 | 42.6903188822782 | 31.2179390274628 | 0.942265745915417 |
| HFpEF_BBJ | GCST90274826 | MMP1 | IVW_RE | 5 | -0.0415218392823842 | 0.120056869949092 | 0.729454377289666 | 0.959328384069214 | 0.758-1.214 | 5.47712336712178 | 4 | 0.241747684519374 | -0.0698667267461441 | 0.0645657844667049 | 98.1041044254409 | 42.6903188822782 | 31.2179390274628 | 0.942265745915417 |
| HFpEF_BBJ | GCST90274826 | MMP1 | Simple_mode | 5 | 0.0430316898540061 | 0.171945574203155 | 0.802383632319724 | 1.04397097761428 | 0.745-1.462 | 5.47712336712178 | 4 | 0.241747684519374 | -0.0698667267461441 | 0.0645657844667049 | 98.1041044254409 | 42.6903188822782 | 31.2179390274628 | 0.942265745915417 |
| HFpEF_BBJ | GCST90274826 | MMP1 | Weighted_median | 5 | 0.0423562904777793 | 0.126301210959502 | 0.737354037388393 | 1.04326611832476 | 0.814-1.336 | 5.47712336712178 | 4 | 0.241747684519374 | -0.0698667267461441 | 0.0645657844667049 | 98.1041044254409 | 42.6903188822782 | 31.2179390274628 | 0.942265745915417 |
| HFpEF_BBJ | GCST90274826 | MMP1 | Weighted_mode | 5 | 0.0581827151344142 | 0.137213060999476 | 0.671542548066775 | 1.05990863936844 | 0.810-1.387 | 5.47712336712178 | 4 | 0.241747684519374 | -0.0698667267461441 | 0.0645657844667049 | 98.1041044254409 | 42.6903188822782 | 31.2179390274628 | 0.942265745915417 |
| HFpEF_BBJ | GCST90274831 | OSM | Egger | 3 | -0.302409075576026 | 0.5037694272668 | 0.548311228046223 | 0.739035681597786 | 0.275-1.984 | 0.579238714048427 | 2 | 0.748548443064088 | 0.0318667586098564 | 0.618092010476963 | 98.2766949873406 | 58.3030393237461 | 30.1061922644664 | 0.942265745915417 |
| HFpEF_BBJ | GCST90274831 | OSM | IVW_FE | 3 | -0.0576149891338996 | 0.11268017105086 | 0.609130953905209 | 0.944013332869538 | 0.757-1.177 | 0.579238714048427 | 2 | 0.748548443064088 | 0.0318667586098564 | 0.618092010476963 | 98.2766949873406 | 58.3030393237461 | 30.1061922644664 | 0.942265745915417 |
| HFpEF_BBJ | GCST90274831 | OSM | IVW_RE | 3 | -0.0576149891338996 | 0.11268017105086 | 0.609130953905209 | 0.944013332869538 | 0.757-1.177 | 0.579238714048427 | 2 | 0.748548443064088 | 0.0318667586098564 | 0.618092010476963 | 98.2766949873406 | 58.3030393237461 | 30.1061922644664 | 0.942265745915417 |
| HFpEF_BBJ | GCST90274831 | OSM | Simple_mode | 3 | -0.134136538631691 | 0.161552887596441 | 0.406372070926418 | 0.874470657424655 | 0.637-1.200 | 0.579238714048427 | 2 | 0.748548443064088 | 0.0318667586098564 | 0.618092010476963 | 98.2766949873406 | 58.3030393237461 | 30.1061922644664 | 0.942265745915417 |
| HFpEF_BBJ | GCST90274831 | OSM | Weighted_median | 3 | -0.0728186823046077 | 0.128498089172654 | 0.570924286474936 | 0.929769398387679 | 0.723-1.196 | 0.579238714048427 | 2 | 0.748548443064088 | 0.0318667586098564 | 0.618092010476963 | 98.2766949873406 | 58.3030393237461 | 30.1061922644664 | 0.942265745915417 |
| HFpEF_BBJ | GCST90274831 | OSM | Weighted_mode | 3 | -0.131217901025153 | 0.152298574567079 | 0.388916890933393 | 0.877026648562735 | 0.651-1.182 | 0.579238714048427 | 2 | 0.748548443064088 | 0.0318667586098564 | 0.618092010476963 | 98.2766949873406 | 58.3030393237461 | 30.1061922644664 | 0.942265745915417 |
| HFpEF_BBJ | GCST90274847 | PLAU | Egger | 5 | -0.247354822611891 | 1.56703187825833 | 0.87457558121274 | 0.780863576316878 | 0.036-16.845 | 7.29053969555057 | 4 | 0.121308258395036 | 0.0329127962836625 | 0.830486362247024 | 0 | 54.176604402677 | 40.4527603101732 | 0.942265745915417 |
| HFpEF_BBJ | GCST90274847 | PLAU | IVW_FE | 5 | 0.086699463318368 | 0.0928491401764408 | 0.350424094152896 | 1.09056887451136 | 0.909-1.308 | 7.29053969555057 | 4 | 0.121308258395036 | 0.0329127962836625 | 0.830486362247024 | 0 | 54.176604402677 | 40.4527603101732 | 0.942265745915417 |
| HFpEF_BBJ | GCST90274847 | PLAU | IVW_RE | 5 | 0.086699463318368 | 0.125350978991937 | 0.489154855210614 | 1.09056887451136 | 0.853-1.394 | 7.29053969555057 | 4 | 0.121308258395036 | 0.0329127962836625 | 0.830486362247024 | 0 | 54.176604402677 | 40.4527603101732 | 0.942265745915417 |
| HFpEF_BBJ | GCST90274847 | PLAU | Simple_mode | 5 | 0.0688876361803927 | 0.156509825360816 | 0.65982922678855 | 1.07131582524694 | 0.788-1.456 | 7.29053969555057 | 4 | 0.121308258395036 | 0.0329127962836625 | 0.830486362247024 | 0 | 54.176604402677 | 40.4527603101732 | 0.942265745915417 |
| HFpEF_BBJ | GCST90274847 | PLAU | Weighted_median | 5 | 0.0786775334566409 | 0.122886669633718 | 0.522013555342836 | 1.08185540364365 | 0.850-1.376 | 7.29053969555057 | 4 | 0.121308258395036 | 0.0329127962836625 | 0.830486362247024 | 0 | 54.176604402677 | 40.4527603101732 | 0.942265745915417 |
| HFpEF_BBJ | GCST90274847 | PLAU | Weighted_mode | 5 | 0.0600220201945727 | 0.137843803900776 | 0.663246691902887 | 1.06185992865016 | 0.810-1.391 | 7.29053969555057 | 4 | 0.121308258395036 | 0.0329127962836625 | 0.830486362247024 | 0 | 54.176604402677 | 40.4527603101732 | 0.942265745915417 |
| HFpEF_BBJ | GCST90274835 | SLAMF1 | Egger | 5 | -0.113565200770726 | 0.16298115917251 | 0.485928238548931 | 0.892645993307013 | 0.649-1.229 | 1.76700517461254 | 4 | 0.778513096208584 | 0.0179261127120822 | 0.38594108781678 | 98.8129388544908 | 72.3498162125436 | 35.1479591836735 | 0.995019760679825 |
| HFpEF_BBJ | GCST90274835 | SLAMF1 | IVW_FE | 5 | 0.0119736440478361 | 0.0748118968493979 | 0.872841687990362 | 1.01204561508875 | 0.874-1.172 | 1.76700517461254 | 4 | 0.778513096208584 | 0.0179261127120822 | 0.38594108781678 | 98.8129388544908 | 72.3498162125436 | 35.1479591836735 | 0.995019760679825 |
| HFpEF_BBJ | GCST90274835 | SLAMF1 | IVW_RE | 5 | 0.0119736440478361 | 0.0748118968493979 | 0.872841687990362 | 1.01204561508875 | 0.874-1.172 | 1.76700517461254 | 4 | 0.778513096208584 | 0.0179261127120822 | 0.38594108781678 | 98.8129388544908 | 72.3498162125436 | 35.1479591836735 | 0.995019760679825 |
| HFpEF_BBJ | GCST90274835 | SLAMF1 | Simple_mode | 5 | 0.0508314498807494 | 0.126698469958415 | 0.688272742840321 | 1.05214553908101 | 0.821-1.349 | 1.76700517461254 | 4 | 0.778513096208584 | 0.0179261127120822 | 0.38594108781678 | 98.8129388544908 | 72.3498162125436 | 35.1479591836735 | 0.995019760679825 |
| HFpEF_BBJ | GCST90274835 | SLAMF1 | Weighted_median | 5 | -0.0114469105540884 | 0.0831408707215765 | 0.890492609072225 | 0.988618356055474 | 0.840-1.164 | 1.76700517461254 | 4 | 0.778513096208584 | 0.0179261127120822 | 0.38594108781678 | 98.8129388544908 | 72.3498162125436 | 35.1479591836735 | 0.995019760679825 |
| HFpEF_BBJ | GCST90274835 | SLAMF1 | Weighted_mode | 5 | -0.012400290301736 | 0.0856368540630357 | 0.884868101488548 | 0.987676276487805 | 0.835-1.168 | 1.76700517461254 | 4 | 0.778513096208584 | 0.0179261127120822 | 0.38594108781678 | 98.8129388544908 | 72.3498162125436 | 35.1479591836735 | 0.995019760679825 |
| HFpEF_BBJ | GCST90274836 | SULT1A1 | Egger | 3 | 0.205069405448465 | 0.272621585033967 | 0.451923186332661 | 1.22761026484745 | 0.719-2.095 | 1.85060429395829 | 2 | 0.396411626402993 | -0.028337977989341 | 0.489473845245564 | 93.1349005594006 | 125.464550072996 | 29.8173476454294 | 0.942265745915417 |
| HFpEF_BBJ | GCST90274836 | SULT1A1 | IVW_FE | 3 | 0.025459692097374 | 0.0736263433495387 | 0.729496061353872 | 1.02578655813242 | 0.888-1.185 | 1.85060429395829 | 2 | 0.396411626402993 | -0.028337977989341 | 0.489473845245564 | 93.1349005594006 | 125.464550072996 | 29.8173476454294 | 0.942265745915417 |

| outcome | gcst | gene | method | n_iv | beta | se | p | OR | OR_95CI | Q | Q_df | Q_p | egger_intercept | egger_intercept_p | I2_GX | mean_F | min_F | FDR |
|---|---|---|---|---|---|---|---|---|---|---|---|---|---|---|---|---|---|---|
| HFpEF_BBJ | GCST90274836 | SULT1A1 | IVW_RE | 3 | 0.025459692097374 | 0.0736263433495387 | 0.729496061353872 | 1.02578655813242 | 0.888-1.185 | 1.85060429395829 | 2 | 0.396411626402993 | -0.028337977989341 | 0.489473845245564 | 93.1349005594006 | 125.464550072996 | 29.8173476454294 | 0.942265745915417 |
| HFpEF_BBJ | GCST90274836 | SULT1A1 | Simple_mode | 3 | -0.0434505612155693 | 0.118761331862215 | 0.714466150233272 | 0.95747988956271 | 0.759-1.208 | 1.85060429395829 | 2 | 0.396411626402993 | -0.028337977989341 | 0.489473845245564 | 93.1349005594006 | 125.464550072996 | 29.8173476454294 | 0.942265745915417 |
| HFpEF_BBJ | GCST90274836 | SULT1A1 | Weighted_median | 3 | 0.0307240073284231 | 0.0841638919201523 | 0.715074273184636 | 1.03120086072813 | 0.874-1.216 | 1.85060429395829 | 2 | 0.396411626402993 | -0.028337977989341 | 0.489473845245564 | 93.1349005594006 | 125.464550072996 | 29.8173476454294 | 0.942265745915417 |
| HFpEF_BBJ | GCST90274836 | SULT1A1 | Weighted_mode | 3 | 0.042870662893295 | 0.10322216216783 | 0.677904580994714 | 1.04380288367488 | 0.853-1.278 | 1.85060429395829 | 2 | 0.396411626402993 | -0.028337977989341 | 0.489473845245564 | 93.1349005594006 | 125.464550072996 | 29.8173476454294 | 0.942265745915417 |
| HFpEF_BBJ | GCST90274843 | TNFSF10 | Egger | 4 | 0.149683583832089 | 0.134709213964709 | 0.266499186170302 | 1.16146667774427 | 0.892-1.512 | 2.06082814793192 | 3 | 0.559878052588196 | -0.0130197946239062 | 0.509158515165535 | 98.985812550098 | 92.7589671852374 | 30.8119074978455 | 0.942265745915417 |
| HFpEF_BBJ | GCST90274843 | TNFSF10 | IVW_FE | 4 | 0.0770888985043482 | 0.0778060888275128 | 0.321791875984857 | 1.08013809478571 | 0.927-1.258 | 2.06082814793192 | 3 | 0.559878052588196 | -0.0130197946239062 | 0.509158515165535 | 98.985812550098 | 92.7589671852374 | 30.8119074978455 | 0.942265745915417 |
| HFpEF_BBJ | GCST90274843 | TNFSF10 | IVW_RE | 4 | 0.0770888985043482 | 0.0778060888275128 | 0.321791875984857 | 1.08013809478571 | 0.927-1.258 | 2.06082814793192 | 3 | 0.559878052588196 | -0.0130197946239062 | 0.509158515165535 | 98.985812550098 | 92.7589671852374 | 30.8119074978455 | 0.942265745915417 |
| HFpEF_BBJ | GCST90274843 | TNFSF10 | Simple_mode | 4 | 0.100340489353682 | 0.138354148771307 | 0.468302473319314 | 1.10554728107741 | 0.843-1.450 | 2.06082814793192 | 3 | 0.559878052588196 | -0.0130197946239062 | 0.509158515165535 | 98.985812550098 | 92.7589671852374 | 30.8119074978455 | 0.942265745915417 |
| HFpEF_BBJ | GCST90274843 | TNFSF10 | Weighted_median | 4 | 0.118299319039778 | 0.0838106564902832 | 0.158095205647139 | 1.12558096876567 | 0.955-1.327 | 2.06082814793192 | 3 | 0.559878052588196 | -0.0130197946239062 | 0.509158515165535 | 98.985812550098 | 92.7589671852374 | 30.8119074978455 | 0.942265745915417 |
| HFpEF_BBJ | GCST90274843 | TNFSF10 | Weighted_mode | 4 | 0.116960988652031 | 0.0821591821131058 | 0.154565197277977 | 1.12407557713169 | 0.957-1.320 | 2.06082814793192 | 3 | 0.559878052588196 | -0.0130197946239062 | 0.509158515165535 | 98.985812550098 | 92.7589671852374 | 30.8119074978455 | 0.942265745915417 |
| HFpEF_BBJ | GCST90274844 | TNFSF11 | Egger | 4 | 0.413381946597193 | 0.429119268955225 | 0.335383718278559 | 1.5119223892778 | 0.652-3.506 | 3.43917382044672 | 3 | 0.328737180909084 | -0.0456301347607373 | 0.395185584918257 | 99.094985693298 | 105.02307180554 | 42.5104 | 0.942265745915417 |
| HFpEF_BBJ | GCST90274844 | TNFSF11 | IVW_FE | 4 | 0.0565365004510255 | 0.0795862011964321 | 0.477468094927711 | 1.05816523760378 | 0.905-1.237 | 3.43917382044672 | 3 | 0.328737180909084 | -0.0456301347607373 | 0.395185584918257 | 99.094985693298 | 105.02307180554 | 42.5104 | 0.942265745915417 |
| HFpEF_BBJ | GCST90274844 | TNFSF11 | IVW_RE | 4 | 0.0565365004510255 | 0.0852126774151086 | 0.50702624065419 | 1.05816523760378 | 0.895-1.251 | 3.43917382044672 | 3 | 0.328737180909084 | -0.0456301347607373 | 0.395185584918257 | 99.094985693298 | 105.02307180554 | 42.5104 | 0.942265745915417 |
| HFpEF_BBJ | GCST90274844 | TNFSF11 | Simple_mode | 4 | 0.119652064998561 | 0.140090469096806 | 0.393046438504399 | 1.12710462419947 | 0.856-1.483 | 3.43917382044672 | 3 | 0.328737180909084 | -0.0456301347607373 | 0.395185584918257 | 99.094985693298 | 105.02307180554 | 42.5104 | 0.942265745915417 |
| HFpEF_BBJ | GCST90274844 | TNFSF11 | Weighted_median | 4 | 0.13072917003764 | 0.0943129285806785 | 0.165709832203146 | 1.13965908568459 | 0.947-1.371 | 3.43917382044672 | 3 | 0.328737180909084 | -0.0456301347607373 | 0.395185584918257 | 99.094985693298 | 105.02307180554 | 42.5104 | 0.942265745915417 |
| HFpEF_BBJ | GCST90274844 | TNFSF11 | Weighted_mode | 4 | 0.139320162794765 | 0.102434645343834 | 0.173801982616882 | 1.14949206568831 | 0.940-1.405 | 3.43917382044672 | 3 | 0.328737180909084 | -0.0456301347607373 | 0.395185584918257 | 99.094985693298 | 105.02307180554 | 42.5104 | 0.942265745915417 |
| HFpEF_BBJ | GCST90274846 | TNFSF12 | Egger | 3 | -1.90303027179186 | 1.38341202571383 | 0.168943561053747 | 0.149116071672191 | 0.010-2.244 | 14.0130285390599 | 2 | 0.0009059610268848 | 0.171679889155337 | 0.187644541634953 | 75.3541299716556 | 50.6837419398549 | 30.647296 | 0.942265745915417 |
| HFpEF_BBJ | GCST90274846 | TNFSF12 | IVW_FE | 3 | -0.12700014628576 | 0.137520774652495 | 0.355747795435089 | 0.880733543758372 | 0.673-1.153 | 14.0130285390599 | 2 | 0.0009059610268848 | 0.171679889155337 | 0.187644541634953 | 75.3541299716556 | 50.6837419398549 | 30.647296 | 0.942265745915417 |
| HFpEF_BBJ | GCST90274846 | TNFSF12 | IVW_RE | 3 | -0.12700014628576 | 0.364015029709602 | 0.727174073808658 | 0.880733543758372 | 0.432-1.798 | 14.0130285390599 | 2 | 0.0009059610268848 | 0.171679889155337 | 0.187644541634953 | 75.3541299716556 | 50.6837419398549 | 30.647296 | 0.942265745915417 |
| HFpEF_BBJ | GCST90274846 | TNFSF12 | Simple_mode | 3 | 0.392122932425224 | 0.371401582483787 | 0.291063115126381 | 1.48011965491748 | 0.715-3.065 | 14.0130285390599 | 2 | 0.0009059610268848 | 0.171679889155337 | 0.187644541634953 | 75.3541299716556 | 50.6837419398549 | 30.647296 | 0.942265745915417 |
| HFpEF_BBJ | GCST90274846 | TNFSF12 | Weighted_median | 3 | -0.118252339139906 | 0.180715796415268 | 0.512882925956409 | 0.888471828108562 | 0.623-1.266 | 14.0130285390599 | 2 | 0.0009059610268848 | 0.171679889155337 | 0.187644541634953 | 75.3541299716556 | 50.6837419398549 | 30.647296 | 0.942265745915417 |
| HFpEF_BBJ | GCST90274846 | TNFSF12 | Weighted_mode | 3 | -0.488255967581671 | 0.172415743645224 | 0.0046279180732222 | 0.613695766715324 | 0.438-0.860 | 14.0130285390599 | 2 | 0.0009059610268848 | 0.171679889155337 | 0.187644541634953 | 75.3541299716556 | 50.6837419398549 | 30.647296 | 0.942265745915417 |
| HFpEF_BBJ | GCST90274848 | VEGFA | Egger | 3 | 0.0286880669856411 | 0.0661057796113008 | 0.664308668557294 | 1.02910353303576 | 0.904-1.171 | 0.33808710162013 | 2 | 0.844472125140052 | -0.0031262726098599 | 0.858082669627498 | 99.8570558593578 | 537.612225935247 | 51.2998758126963 | 0.942265745915417 |
| HFpEF_BBJ | GCST90274848 | VEGFA | IVW_FE | 3 | 0.0191717066332602 | 0.0392137887632535 | 0.624910955488635 | 1.01935666389218 | 0.944-1.101 | 0.33808710162013 | 2 | 0.844472125140052 | -0.0031262726098599 | 0.858082669627498 | 99.8570558593578 | 537.612225935247 | 51.2998758126963 | 0.942265745915417 |
| HFpEF_BBJ | GCST90274848 | VEGFA | IVW_RE | 3 | 0.0191717066332602 | 0.0392137887632535 | 0.624910955488635 | 1.01935666389218 | 0.944-1.101 | 0.33808710162013 | 2 | 0.844472125140052 | -0.0031262726098599 | 0.858082669627498 | 99.8570558593578 | 537.612225935247 | 51.2998758126963 | 0.942265745915417 |
| HFpEF_BBJ | GCST90274848 | VEGFA | Simple_mode | 3 | 0.0380927639200468 | 0.0645250140853095 | 0.554951642265285 | 1.03882759412889 | 0.915-1.179 | 0.33808710162013 | 2 | 0.844472125140052 | -0.0031262726098599 | 0.858082669627498 | 99.8570558593578 | 537.612225935247 | 51.2998758126963 | 0.942265745915417 |
| HFpEF_BBJ | GCST90274848 | VEGFA | Weighted_median | 3 | 0.0212594085059783 | 0.0396949652042032 | 0.592256185122181 | 1.02148699968762 | 0.945-1.104 | 0.33808710162013 | 2 | 0.844472125140052 | -0.0031262726098599 | 0.858082669627498 | 99.8570558593578 | 537.612225935247 | 51.2998758126963 | 0.942265745915417 |
| HFpEF_BBJ | GCST90274848 | VEGFA | Weighted_mode | 3 | 0.0216734688667503 | 0.0407786698668682 | 0.595079037786234 | 1.02191004454024 | 0.943-1.107 | 0.33808710162013 | 2 | 0.844472125140052 | -0.0031262726098599 | 0.858082669627498 | 99.8570558593578 | 537.612225935247 | 51.2998758126963 | 0.942265745915417 |

| outcome | gcst | gene | method | n_iv | beta | se | p | OR | OR_95CI | Q | Q_df | Q_p | egger_intercept | egger_intercept_p | I2_GX | mean_F | min_F | FDR |
|---|---|---|---|---|---|---|---|---|---|---|---|---|---|---|---|---|---|---|
| HFrEFmeta | GCST90274764 | CCL11 | Egger | 3 | 0.842690262995819 | 2.46157861584998 | 0.732097041850644 | 2.3226070030358 | 0.019-289.277 | 1.36919720767856 | 2 | 0.504292610072294 | -0.0593057512585018 | 0.758445954467843 | 98.0327263822551 | 40.5752354404604 | 37.8271242014812 | 0.786485638701694 |
| HFrEFmeta | GCST90274764 | CCL11 | IVW_FE | 3 | 0.086188766695342 | 0.0790551068023044 | 0.275608957999911 | 1.09001206686197 | 0.934-1.273 | 1.36919720767856 | 2 | 0.504292610072294 | -0.0593057512585018 | 0.758445954467843 | 98.0327263822551 | 40.5752354404604 | 37.8271242014812 | 0.786485638701694 |
| HFrEFmeta | GCST90274764 | CCL11 | IVW_RE | 3 | 0.086188766695342 | 0.0790551068023044 | 0.275608957999911 | 1.09001206686197 | 0.934-1.273 | 1.36919720767856 | 2 | 0.504292610072294 | -0.0593057512585018 | 0.758445954467843 | 98.0327263822551 | 40.5752354404604 | 37.8271242014812 | 0.786485638701694 |
| HFrEFmeta | GCST90274764 | CCL11 | Simple_mode | 3 | 0.13704248871245 | 0.121648313277206 | 0.259934244923324 | 1.14687687680702 | 0.904-1.456 | 1.36919720767856 | 2 | 0.504292610072294 | -0.0593057512585018 | 0.758445954467843 | 98.0327263822551 | 40.5752354404604 | 37.8271242014812 | 0.786485638701694 |
| HFrEFmeta | GCST90274764 | CCL11 | Weighted_median | 3 | 0.111823045850544 | 0.100114849288158 | 0.264016708275095 | 1.11831495266397 | 0.919-1.361 | 1.36919720767856 | 2 | 0.504292610072294 | -0.0593057512585018 | 0.758445954467843 | 98.0327263822551 | 40.5752354404604 | 37.8271242014812 | 0.786485638701694 |
| HFrEFmeta | GCST90274764 | CCL11 | Weighted_mode | 3 | 0.138386210496182 | 0.121626841469589 | 0.255206785559033 | 1.14841899610726 | 0.905-1.458 | 1.36919720767856 | 2 | 0.504292610072294 | -0.0593057512585018 | 0.758445954467843 | 98.0327263822551 | 40.5752354404604 | 37.8271242014812 | 0.786485638701694 |
| HFrEFmeta | GCST90274824 | CCL13 | Egger | 4 | 0.0505761754348602 | 0.083040262424942 | 0.542487278060454 | 1.05187698749016 | 0.894-1.238 | 0.346219989847107 | 3 | 0.951113717404279 | 0.0028876111012712 | 0.845543243364459 | 99.3666061798625 | 178.038920891456 | 81.5422579003901 | 0.394668690415527 |
| HFrEFmeta | GCST90274824 | CCL13 | IVW_FE | 4 | 0.065443721348946 | 0.032727682551757 | 0.0455386950479454 | 1.06763265069731 | 1.001-1.138 | 0.346219989847107 | 3 | 0.951113717404279 | 0.0028876111012712 | 0.845543243364459 | 99.3666061798625 | 178.038920891456 | 81.5422579003901 | 0.394668690415527 |
| HFrEFmeta | GCST90274824 | CCL13 | IVW_RE | 4 | 0.065443721348946 | 0.032727682551757 | 0.0455386950479454 | 1.06763265069731 | 1.001-1.138 | 0.346219989847107 | 3 | 0.951113717404279 | 0.0028876111012712 | 0.845543243364459 | 99.3666061798625 | 178.038920891456 | 81.5422579003901 | 0.394668690415527 |
| HFrEFmeta | GCST90274824 | CCL13 | Simple_mode | 4 | 0.067296606943922 | 0.0490306531259442 | 0.169894924172517 | 1.06961268567918 | 0.972-1.178 | 0.346219989847107 | 3 | 0.951113717404279 | 0.0028876111012712 | 0.845543243364459 | 99.3666061798625 | 178.038920891456 | 81.5422579003901 | 0.394668690415527 |
| HFrEFmeta | GCST90274824 | CCL13 | Weighted_median | 4 | 0.066523505816614 | 0.0373551927519076 | 0.0749390986582427 | 1.06878608646966 | 0.993-1.150 | 0.346219989847107 | 3 | 0.951113717404279 | 0.0028876111012712 | 0.845543243364459 | 99.3666061798625 | 178.038920891456 | 81.5422579003901 | 0.394668690415527 |
| HFrEFmeta | GCST90274824 | CCL13 | Weighted_mode | 4 | 0.0641272128816329 | 0.0438642312811264 | 0.143755536953842 | 1.06622802807435 | 0.978-1.162 | 0.346219989847107 | 3 | 0.951113717404279 | 0.0028876111012712 | 0.845543243364459 | 99.3666061798625 | 178.038920891456 | 81.5422579003901 | 0.394668690415527 |
| HFrEFmeta | GCST90274765 | CCL19 | Egger | 3 | -0.028390243390133 | 0.197770655123666 | 0.885854764273692 | 0.972008972701295 | 0.660-1.432 | 6.49265508615703 | 2 | 0.0389168662327294 | 0.0133976915032074 | 0.807956576118019 | 99.6143469392923 | 181.950528382943 | 74.162491349481 | 0.943350627833724 |
| HFrEFmeta | GCST90274765 | CCL19 | IVW_FE | 3 | 0.0145511233646699 | 0.0359017549394569 | 0.685254097724068 | 1.01465750633118 | 0.946-1.089 | 6.49265508615703 | 2 | 0.0389168662327294 | 0.0133976915032074 | 0.807956576118019 | 99.6143469392923 | 181.950528382943 | 74.162491349481 | 0.943350627833724 |
| HFrEFmeta | GCST90274765 | CCL19 | IVW_RE | 3 | 0.0145511233646699 | 0.064686230862284 | 0.822018703947812 | 1.01465750633118 | 0.894-1.152 | 6.49265508615703 | 2 | 0.0389168662327294 | 0.0133976915032074 | 0.807956576118019 | 99.6143469392923 | 181.950528382943 | 74.162491349481 | 0.943350627833724 |
| HFrEFmeta | GCST90274765 | CCL19 | Simple_mode | 3 | -0.0604500924393226 | 0.0652371767072379 | 0.354123709745827 | 0.941340747866588 | 0.828-1.070 | 6.49265508615703 | 2 | 0.0389168662327294 | 0.0133976915032074 | 0.807956576118019 | 99.6143469392923 | 181.950528382943 | 74.162491349481 | 0.943350627833724 |
| HFrEFmeta | GCST90274765 | CCL19 | Weighted_median | 3 | 0.0032220393621583 | 0.0428228446378994 | 0.940022857439995 | 1.00322723571043 | 0.922-1.091 | 6.49265508615703 | 2 | 0.0389168662327294 | 0.0133976915032074 | 0.807956576118019 | 99.6143469392923 | 181.950528382943 | 74.162491349481 | 0.943350627833724 |
| HFrEFmeta | GCST90274765 | CCL19 | Weighted_mode | 3 | -0.0395006816219806 | 0.0484447043440034 | 0.4148567353924 | 0.961269298768092 | 0.874-1.057 | 6.49265508615703 | 2 | 0.0389168662327294 | 0.0133976915032074 | 0.807956576118019 | 99.6143469392923 | 181.950528382943 | 74.162491349481 | 0.943350627833724 |
| HFrEFmeta | GCST90274821 | CCL2 | Egger | 3 | -0.112891565005938 | 0.0872689514384414 | 0.195801842713973 | 0.89324751415363 | 0.753-1.060 | 2.43357396552526 | 2 | 0.296180272074079 | 0.0214912933359043 | 0.1698561631755 | 97.7668361308266 | 168.886277333147 | 51.7432384718593 | 0.943350627833724 |
| HFrEFmeta | GCST90274821 | CCL2 | IVW_FE | 3 | -0.004854595266722 | 0.037699414452087 | 0.897538769797326 | 0.995157169235881 | 0.924-1.071 | 2.43357396552526 | 2 | 0.296180272074079 | 0.0214912933359043 | 0.1698561631755 | 97.7668361308266 | 168.886277333147 | 51.7432384718593 | 0.943350627833724 |
| HFrEFmeta | GCST90274821 | CCL2 | IVW_RE | 3 | -0.004854595266722 | 0.0415854956640195 | 0.907067911378581 | 0.995157169235881 | 0.917-1.080 | 2.43357396552526 | 2 | 0.296180272074079 | 0.0214912933359043 | 0.1698561631755 | 97.7668361308266 | 168.886277333147 | 51.7432384718593 | 0.943350627833724 |
| HFrEFmeta | GCST90274821 | CCL2 | Simple_mode | 3 | 0.0686656975657431 | 0.0701853554560208 | 0.327902269515593 | 1.07107808527965 | 0.933-1.229 | 2.43357396552526 | 2 | 0.296180272074079 | 0.0214912933359043 | 0.1698561631755 | 97.7668361308266 | 168.886277333147 | 51.7432384718593 | 0.943350627833724 |
| HFrEFmeta | GCST90274821 | CCL2 | Weighted_median | 3 | -0.0040108294718598 | 0.0417172944862014 | 0.923406931332664 | 0.995997203161903 | 0.918-1.081 | 2.43357396552526 | 2 | 0.296180272074079 | 0.0214912933359043 | 0.1698561631755 | 97.7668361308266 | 168.886277333147 | 51.7432384718593 | 0.943350627833724 |
| HFrEFmeta | GCST90274821 | CCL2 | Weighted_mode | 3 | -0.050239131826658 | 0.0468836934245545 | 0.283913477981345 | 0.951001982466261 | 0.868-1.043 | 2.43357396552526 | 2 | 0.296180272074079 | 0.0214912933359043 | 0.1698561631755 | 97.7668361308266 | 168.886277333147 | 51.7432384718593 | 0.943350627833724 |
| HFrEFmeta | GCST90274767 | CCL23 | Egger | 3 | -0.0057592316820071 | 0.0746598227140981 | 0.938512460526103 | 0.994257320900812 | 0.859-1.151 | 0.998543804360481 | 2 | 0.606972434171581 | 0.0021416857762047 | 0.946401678532935 | 97.8351637864728 | 383.69513350851 | 29.7904682622269 | 0.966598277593903 |
| HFrEFmeta | GCST90274767 | CCL23 | IVW_FE | 3 | -0.0010083774722589 | 0.0240806066925839 | 0.966598277593903 | 0.998992130769457 | 0.953-1.047 | 0.998543804360481 | 2 | 0.606972434171581 | 0.0021416857762047 | 0.946401678532935 | 97.8351637864728 | 383.69513350851 | 29.7904682622269 | 0.966598277593903 |
| HFrEFmeta | GCST90274767 | CCL23 | IVW_RE | 3 | -0.0010083774722589 | 0.0240806066925839 | 0.966598277593903 | 0.998992130769457 | 0.953-1.047 | 0.998543804360481 | 2 | 0.606972434171581 | 0.0021416857762047 | 0.946401678532935 | 97.8351637864728 | 383.69513350851 | 29.7904682622269 | 0.966598277593903 |
| HFrEFmeta | GCST90274767 | CCL23 | Simple_mode | 3 | -0.0203243687215764 | 0.0409722532548152 | 0.619857714144152 | 0.979880779076464 | 0.904-1.062 | 0.998543804360481 | 2 | 0.606972434171581 | 0.0021416857762047 | 0.946401678532935 | 97.8351637864728 | 383.69513350851 | 29.7904682622269 | 0.966598277593903 |
| HFrEFmeta | GCST90274767 | CCL23 | Weighted_median | 3 | -0.0040116293366515 | 0.024752100248599 | 0.871248934460074 | 0.995996406499126 | 0.949-1.046 | 0.998543804360481 | 2 | 0.606972434171581 | 0.0021416857762047 | 0.946401678532935 | 97.8351637864728 | 383.69513350851 | 29.7904682622269 | 0.966598277593903 |
| HFrEFmeta | GCST90274767 | CCL23 | Weighted_mode | 3 | -0.0041694913245649 | 0.0245585275806073 | 0.865184933212329 | 0.995839188936107 | 0.949-1.045 | 0.998543804360481 | 2 | 0.606972434171581 | 0.0021416857762047 | 0.946401678532935 | 97.8351637864728 | 383.69513350851 | 29.7904682622269 | 0.966598277593903 |
| HFrEFmeta | GCST90274768 | CCL25 | Egger | 4 | -0.0207791909948819 | 0.0716058844336615 | 0.771672174572069 | 0.979435208808278 | 0.851-1.127 | 16.7489342555149 | 3 | 0.00079593295657 | -0.0094892953062369 | 0.740063326000368 | 99.8952399433557 | 778.881661853397 | 61.9022234989946 | 0.786485638701694 |
| HFrEFmeta | GCST90274768 | CCL25 | IVW_FE | 4 | -0.0391477771817692 | 0.0161178063090683 | 0.015146685204968 | 0.961608594837889 | 0.932-0.992 | 16.7489342555149 | 3 | 0.00079593295657 | -0.0094892953062369 | 0.740063326000368 | 99.8952399433557 | 778.881661853397 | 61.9022234989946 | 0.786485638701694 |
| HFrEFmeta | GCST90274768 | CCL25 | IVW_RE | 4 | -0.0391477771817692 | 0.0380836788340458 | 0.303977553682266 | 0.961608594837889 | 0.892-1.036 | 16.7489342555149 | 3 | 0.00079593295657 | -0.0094892953062369 | 0.740063326000368 | 99.8952399433557 | 778.881661853397 | 61.9022234989946 | 0.786485638701694 |
| HFrEFmeta | GCST90274768 | CCL25 | Simple_mode | 4 | 0.042305989827166 | 0.0576519234435734 | 0.463059978718069 | 1.04321364268004 | 0.932-1.168 | 16.7489342555149 | 3 | 0.00079593295657 | -0.0094892953062369 | 0.740063326000368 | 99.8952399433557 | 778.881661853397 | 61.9022234989946 | 0.786485638701694 |
| HFrEFmeta | GCST90274768 | CCL25 | Weighted_median | 4 | -0.0341468700125349 | 0.0181390049232778 | 0.0597667147673486 | 0.966429554692855 | 0.933-1.001 | 16.7489342555149 | 3 | 0.00079593295657 | -0.0094892953062369 | 0.740063326000368 | 99.8952399433557 | 778.881661853397 | 61.9022234989946 | 0.786485638701694 |
| HFrEFmeta | GCST90274768 | CCL25 | Weighted_mode | 4 | -0.0201415938474719 | 0.0186164203125508 | 0.279285298995411 | 0.980059893030763 | 0.945-1.016 | 16.7489342555149 | 3 | 0.00079593295657 | -0.0094892953062369 | 0.740063326000368 | 99.8952399433557 | 778.881661853397 | 61.9022234989946 | 0.786485638701694 |
| HFrEFmeta | GCST90274825 | CCL3 | Egger | 4 | 0.0460066181294029 | 0.0469828118879016 | 0.327470141783387 | 1.04708134065381 | 0.955-1.148 | 1.32649781090563 | 3 | 0.72285073236628 | 0.003920139784792 | 0.74742964454239 | 99.6281113845013 | 275.473087356253 | 29.7226886145405 | 0.394668690415527 |
| HFrEFmeta | GCST90274825 | CCL3 | IVW_FE | 4 | 0.0586830213761356 | 0.0256487955961765 | 0.0221407521119339 | 1.06043905094942 | 1.008-1.115 | 1.32649781090563 | 3 | 0.72285073236628 | 0.003920139784792 | 0.74742964454239 | 99.6281113845013 | 275.473087356253 | 29.7226886145405 | 0.394668690415527 |
| HFrEFmeta | GCST90274825 | CCL3 | IVW_RE | 4 | 0.0586830213761356 | 0.0256487955961765 | 0.0221407521119339 | 1.06043905094942 | 1.008-1.115 | 1.32649781090563 | 3 | 0.72285073236628 | 0.003920139784792 | 0.74742964454239 | 99.6281113845013 | 275.473087356253 | 29.7226886145405 | 0.394668690415527 |
| HFrEFmeta | GCST90274825 | CCL3 | Simple_mode | 4 | 0.127555336674723 | 0.0459123425427207 | 0.0054654855658469 | 1.13604773160562 | 1.038-1.243 | 1.32649781090563 | 3 | 0.72285073236628 | 0.003920139784792 | 0.74742964454239 | 99.6281113845013 | 275.473087356253 | 29.7226886145405 | 0.394668690415527 |
| HFrEFmeta | GCST90274825 | CCL3 | Weighted_median | 4 | 0.0569004781096494 | 0.0269322554358943 | 0.0346242208277074 | 1.05855045621063 | 1.004-1.116 | 1.32649781090563 | 3 | 0.72285073236628 | 0.003920139784792 | 0.74742964454239 | 99.6281113845013 | 275.473087356253 | 29.7226886145405 | 0.394668690415527 |
| HFrEFmeta | GCST90274825 | CCL3 | Weighted_mode | 4 | 0.0578881199413592 | 0.0255465371717776 | 0.0234521820476633 | 1.05959644136648 | 1.008-1.114 | 1.32649781090563 | 3 | 0.72285073236628 | 0.003920139784792 | 0.74742964454239 | 99.6281113845013 | 275.473087356253 | 29.7226886145405 | 0.394668690415527 |
| HFrEFmeta | GCST90274823 | CCL7 | Egger | 3 | 0.44960333798402 | 1.68504619432314 | 0.789608068759727 | 1.56769021898039 | 0.058-42.619 | 0.115277516845752 | 2 | 0.943990894610503 | -0.0479678894360728 | 0.761361889388053 | 0 | 36.9605752131616 | 31.0852969632658 | 0.786485638701694 |
| HFrEFmeta | GCST90274823 | CCL7 | IVW_FE | 3 | -0.0616628769217506 | 0.0722258098069704 | 0.393242819350847 | 0.940199796418851 | 0.816-1.083 | 0.115277516845752 | 2 | 0.943990894610503 | -0.0479678894360728 | 0.761361889388053 | 0 | 36.9605752131616 | 31.0852969632658 | 0.786485638701694 |
| HFrEFmeta | GCST90274823 | CCL7 | IVW_RE | 3 | -0.0616628769217506 | 0.0722258098069704 | 0.393242819350847 | 0.940199796418851 | 0.816-1.083 | 0.115277516845752 | 2 | 0.943990894610503 | -0.0479678894360728 | 0.761361889388053 | 0 | 36.9605752131616 | 31.0852969632658 | 0.786485638701694 |
| HFrEFmeta | GCST90274823 | CCL7 | Simple_mode | 3 | -0.0427118880661363 | 0.0934128946632186 | 0.64750027304641 | 0.958187415531299 | 0.798-1.151 | 0.115277516845752 | 2 | 0.943990894610503 | -0.0479678894360728 | 0.761361889388053 | 0 | 36.9605752131616 | 31.0852969632658 | 0.786485638701694 |
| HFrEFmeta | GCST90274823 | CCL7 | Weighted_median | 3 | -0.0530044782198858 | 0.0835537804642172 | 0.525835740350067 | 0.948375765437577 | 0.805-1.117 | 0.115277516845752 | 2 | 0.943990894610503 | -0.0479678894360728 | 0.761361889388053 | 0 | 36.9605752131616 | 31.0852969632658 | 0.786485638701694 |
| HFrEFmeta | GCST90274823 | CCL7 | Weighted_mode | 3 | -0.0427118880661363 | 0.0933423701963789 | 0.647252010888804 | 0.958187415531299 | 0.798-1.151 | 0.115277516845752 | 2 | 0.943990894610503 | -0.0479678894360728 | 0.761361889388053 | 0 | 36.9605752131616 | 31.0852969632658 | 0.786485638701694 |
| HFrEFmeta | GCST90274771 | CD244 | Egger | 3 | 0.0573260075626601 | 0.0893614402265832 | 0.521193202656836 | 1.05900099645952 | 0.889-1.262 | 0.556968688268191 | 2 | 0.75693011805357 | 0.0032941852621936 | 0.79251594993032 | 99.2908493267768 | 129.245009817383 | 31.2179390274628 | 0.42062474430794 |
| HFrEFmeta | GCST90274771 | CD244 | IVW_FE | 3 | 0.0780393783812759 | 0.0422463383305536 | 0.0647114991242985 | 1.08116523236858 | 0.995-1.174 | 0.556968688268191 | 2 | 0.75693011805357 | 0.0032941852621936 | 0.79251594993032 | 99.2908493267768 | 129.245009817383 | 31.2179390274628 | 0.42062474430794 |
| HFrEFmeta | GCST90274771 | CD244 | IVW_RE | 3 | 0.0780393783812759 | 0.0422463383305536 | 0.0647114991242985 | 1.08116523236858 | 0.995-1.174 | 0.556968688268191 | 2 | 0.75693011805357 | 0.0032941852621936 | 0.79251594993032 | 99.2908493267768 | 129.245009817383 | 31.2179390274628 | 0.42062474430794 |
| HFrEFmeta | GCST90274771 | CD244 | Simple_mode | 3 | 0.0553003283494023 | 0.0622750667624525 | 0.374540154758053 | 1.05685797142761 | 0.935-1.194 | 0.556968688268191 | 2 | 0.75693011805357 | 0.0032941852621936 | 0.79251594993032 | 99.2908493267768 | 129.245009817383 | 31.2179390274628 | 0.42062474430794 |
| HFrEFmeta | GCST90274771 | CD244 | Weighted_median | 3 | 0.0729946505217503 | 0.0444342453319456 | 0.100433299553057 | 1.07572478233299 | 0.986-1.174 | 0.556968688268191 | 2 | 0.75693011805357 | 0.0032941852621936 | 0.79251594993032 | 99.2908493267768 | 129.245009817383 | 31.2179390274628 | 0.42062474430794 |
| HFrEFmeta | GCST90274771 | CD244 | Weighted_mode | 3 | 0.071121008053684 | 0.0444974333648948 | 0.10997242664792 | 1.07371114570349 | 0.984-1.172 | 0.556968688268191 | 2 | 0.75693011805357 | 0.0032941852621936 | 0.79251594993032 | 99.2908493267768 | 129.245009817383 | 31.2179390274628 | 0.42062474430794 |
| HFrEFmeta | GCST90274775 | CDCP1 | Egger | 5 | 0.0223933610823529 | 0.0783260916979659 | 0.774955383924919 | 1.02264597448969 | 0.877-1.192 | 3.70926831506598 | 4 | 0.446779335165676 | -0.0010146298042638 | 0.934963831397199 | 99.4361591084747 | 155.06966488374 | 49.4839476813318 | 0.943350627833724 |
| HFrEFmeta | GCST90274775 | CDCP1 | IVW_FE | 5 | 0.0167576077345562 | 0.0332639676527236 | 0.614418389795193 | 1.01689880404455 | 0.953-1.085 | 3.70926831506598 | 4 | 0.446779335165676 | -0.0010146298042638 | 0.934963831397199 | 99.4361591084747 | 155.06966488374 | 49.4839476813318 | 0.943350627833724 |
| HFrEFmeta | GCST90274775 | CDCP1 | IVW_RE | 5 | 0.0167576077345562 | 0.0332639676527236 | 0.614418389795193 | 1.01689880404455 | 0.953-1.085 | 3.70926831506598 | 4 | 0.446779335165676 | -0.0010146298042638 | 0.934963831397199 | 99.4361591084747 | 155.06966488374 | 49.4839476813318 | 0.943350627833724 |
| HFrEFmeta | GCST90274775 | CDCP1 | Simple_mode | 5 | 0.0351151886371174 | 0.0551060914092092 | 0.523975819162195 | 1.03573900729324 | 0.930-1.154 | 3.70926831506598 | 4 | 0.446779335165676 | -0.0010146298042638 | 0.934963831397199 | 99.4361591084747 | 155.06966488374 | 49.4839476813318 | 0.943350627833724 |
| HFrEFmeta | GCST90274775 | CDCP1 | Weighted_median | 5 | 0.0284470850230436 | 0.0385420076515119 | 0.460465836235118 | 1.02885556752546 | 0.954-1.110 | 3.70926831506598 | 4 | 0.446779335165676 | -0.0010146298042638 | 0.934963831397199 | 99.4361591084747 | 155.06966488374 | 49.4839476813318 | 0.943350627833724 |
| HFrEFmeta | GCST90274775 | CDCP1 | Weighted_mode | 5 | 0.0300734516065215 | 0.0408782579544386 | 0.461923456680087 | 1.03053022527427 | 0.951-1.116 | 3.70926831506598 | 4 | 0.446779335165676 | -0.0010146298042638 | 0.934963831397199 | 99.4361591084747 | 155.06966488374 | 49.4839476813318 | 0.943350627833724 |
| HFrEFmeta | GCST90274777 | CST5 | Egger | 5 | 0.073600392194341 | 0.171040336582506 | 0.666970047653745 | 1.07637659105581 | 0.770-1.505 | 4.97065408553357 | 4 | 0.290321845307288 | -0.0011481132807315 | 0.953358723620847 | 97.5517391576807 | 72.2269412408816 | 29.8674959437534 | 0.786485638701694 |
| HFrEFmeta | GCST90274777 | CST5 | IVW_FE | 5 | 0.0641766298359038 | 0.0446233855630814 | 0.150381912907194 | 1.06628071911796 | 0.977-1.164 | 4.97065408553357 | 4 | 0.290321845307288 | -0.0011481132807315 | 0.953358723620847 | 97.5517391576807 | 72.2269412408816 | 29.8674959437534 | 0.786485638701694 |
| HFrEFmeta | GCST90274777 | CST5 | IVW_RE | 5 | 0.0641766298359038 | 0.0497438381735336 | 0.197001255128477 | 1.06628071911796 | 0.967-1.175 | 4.97065408553357 | 4 | 0.290321845307288 | -0.0011481132807315 | 0.953358723620847 | 97.5517391576807 | 72.2269412408816 | 29.8674959437534 | 0.786485638701694 |
| HFrEFmeta | GCST90274777 | CST5 | Simple_mode | 5 | 0.0280273523766962 | 0.102098186622697 | 0.783689866221339 | 1.02842381387228 | 0.842-1.256 | 4.97065408553357 | 4 | 0.290321845307288 | -0.0011481132807315 | 0.953358723620847 | 97.5517391576807 | 72.2269412408816 | 29.8674959437534 | 0.786485638701694 |
| HFrEFmeta | GCST90274777 | CST5 | Weighted_median | 5 | 0.0050360328266762 | 0.0603913044373191 | 0.933541413992481 | 1.00504873495382 | 0.893-1.131 | 4.97065408553357 | 4 | 0.290321845307288 | -0.0011481132807315 | 0.953358723620847 | 97.5517391576807 | 72.2269412408816 | 29.8674959437534 | 0.786485638701694 |
| HFrEFmeta | GCST90274777 | CST5 | Weighted_mode | 5 | -0.0031276647055678 | 0.0664469739484592 | 0.962457369686126 | 0.996877221342387 | 0.875-1.136 | 4.97065408553357 | 4 | 0.290321845307288 | -0.0011481132807315 | 0.953358723620847 | 97.5517391576807 | 72.2269412408816 | 29.8674959437534 | 0.786485638701694 |
| HFrEFmeta | GCST90274778 | CX3CL1 | Egger | 3 | -0.779540391740052 | 1.70769721799137 | 0.648040317222146 | 0.458616746918634 | 0.016-13.034 | 13.4651511896698 | 2 | 0.0011914602839046 | 0.064719422509402 | 0.735214256992135 | 98.1931579901743 | 38.7440487403356 | 31.3185322359396 | 0.786485638701694 |
| HFrEFmeta | GCST90274778 | CX3CL1 | IVW_FE | 3 | -0.208774185870022 | 0.0750166833076555 | 0.0053852707262295 | 0.811578480841515 | 0.701-0.940 | 13.4651511896698 | 2 | 0.0011914602839046 | 0.064719422509402 | 0.735214256992135 | 98.1931579901743 | 38.7440487403356 | 31.3185322359396 | 0.786485638701694 |
| HFrEFmeta | GCST90274778 | CX3CL1 | IVW_RE | 3 | -0.208774185870022 | 0.194647342235482 | 0.283461125317812 | 0.811578480841515 | 0.554-1.189 | 13.4651511896698 | 2 | 0.0011914602839046 | 0.064719422509402 | 0.735214256992135 | 98.1931579901743 | 38.7440487403356 | 31.3185322359396 | 0.786485638701694 |
| HFrEFmeta | GCST90274778 | CX3CL1 | Simple_mode | 3 | 0.0261593048008005 | 0.175201279800479 | 0.881309017147416 | 1.02650446253773 | 0.728-1.447 | 13.4651511896698 | 2 | 0.0011914602839046 | 0.064719422509402 | 0.735214256992135 | 98.1931579901743 | 38.7440487403356 | 31.3185322359396 | 0.786485638701694 |
| HFrEFmeta | GCST90274778 | CX3CL1 | Weighted_median | 3 | -0.193154825745795 | 0.10419817769845 | 0.0637784324058905 | 0.824354332983891 | 0.672-1.011 | 13.4651511896698 | 2 | 0.0011914602839046 | 0.064719422509402 | 0.735214256992135 | 98.1931579901743 | 38.7440487403356 | 31.3185322359396 | 0.786485638701694 |
| HFrEFmeta | GCST90274778 | CX3CL1 | Weighted_mode | 3 | -0.411192637466877 | 0.100019003511711 | 3.93701653673633E-05 | 0.662859227778316 | 0.545-0.806 | 13.4651511896698 | 2 | 0.0011914602839046 | 0.064719422509402 | 0.735214256992135 | 98.1931579901743 | 38.7440487403356 | 31.3185322359396 | 0.786485638701694 |
| HFrEFmeta | GCST90274782 | CXCL5 | Egger | 3 | -0.0228178757028916 | 0.0451049530196077 | 0.612938059400873 | 0.977440483224745 | 0.895-1.068 | 0.950469112370351 | 2 | 0.621739206584222 | 0.0058120147379854 | 0.587309355868546 | 99.7718932051944 | 298.842813701909 | 52.655489809336 | 0.943350627833724 |
| HFrEFmeta | GCST90274782 | CXCL5 | IVW_FE | 3 | -0.0041060848788462 | 0.0290830268870669 | 0.887723857360097 | 0.995902333561452 | 0.941-1.054 | 0.950469112370351 | 2 | 0.621739206584222 | 0.0058120147379854 | 0.587309355868546 | 99.7718932051944 | 298.842813701909 | 52.655489809336 | 0.943350627833724 |
| HFrEFmeta | GCST90274782 | CXCL5 | IVW_RE | 3 | -0.0041060848788462 | 0.0290830268870669 | 0.887723857360097 | 0.995902333561452 | 0.941-1.054 | 0.950469112370351 | 2 | 0.621739206584222 | 0.0058120147379854 | 0.587309355868546 | 99.7718932051944 | 298.842813701909 | 52.655489809336 | 0.943350627833724 |
| HFrEFmeta | GCST90274782 | CXCL5 | Simple_mode | 3 | -0.0176687912939968 | 0.045320229558259 | 0.696636049733243 | 0.982486386520006 | 0.899-1.074 | 0.950469112370351 | 2 | 0.621739206584222 | 0.0058120147379854 | 0.587309355868546 | 99.7718932051944 | 298.842813701909 | 52.655489809336 | 0.943350627833724 |
| HFrEFmeta | GCST90274782 | CXCL5 | Weighted_median | 3 | -0.0112849154332637 | 0.0302322089619928 | 0.708944085543679 | 0.988778520378082 | 0.932-1.049 | 0.950469112370351 | 2 | 0.621739206584222 | 0.0058120147379854 | 0.587309355868546 | 99.7718932051944 | 298.842813701909 | 52.655489809336 | 0.943350627833724 |
| HFrEFmeta | GCST90274782 | CXCL5 | Weighted_mode | 3 | -0.012599795216305 | 0.031312694654005 | 0.687399847962112 | 0.987479249871185 | 0.929-1.050 | 0.950469112370351 | 2 | 0.621739206584222 | 0.0058120147379854 | 0.587309355868546 | 99.7718932051944 | 298.842813701909 | 52.655489809336 | 0.943350627833724 |
| HFrEFmeta | GCST90274788 | FGF21 | Egger | 3 | 0.0717837832696831 | 0.226504641358445 | 0.751304532579177 | 1.07442301071719 | 0.689-1.675 | 1.05415615337867 | 2 | 0.590327343356517 | -0.0110742811442077 | 0.696031931968264 | 99.1582112831081 | 79.230514290957 | 30.5124716553288 | 0.943350627833724 |

| outcome | gcst | gene | method | n_iv | beta | se | p | OR | OR_95CI | Q | Q_df | Q_p | egger_intercept | egger_intercept_p | I2_GX | mean_F | min_F | FDR |
|---|---|---|---|---|---|---|---|---|---|---|---|---|---|---|---|---|---|---|
| HFrEFmeta | GCST90274788 | FGF21 | IVW_FE | 3 | -0.0141516190091242 | 0.0540459232229899 | 0.793441454161037 | 0.985948044464093 | 0.887-1.096 | 1.05415615337867 | 2 | 0.590327343356517 | -0.0110742811442077 | 0.696031931968264 | 99.1582112831081 | 79.230514290957 | 30.5124716553288 | 0.943350627833724 |
| HFrEFmeta | GCST90274788 | FGF21 | IVW_RE | 3 | -0.0141516190091242 | 0.0540459232229899 | 0.793441454161037 | 0.985948044464093 | 0.887-1.096 | 1.05415615337867 | 2 | 0.590327343356517 | -0.0110742811442077 | 0.696031931968264 | 99.1582112831081 | 79.230514290957 | 30.5124716553288 | 0.943350627833724 |
| HFrEFmeta | GCST90274788 | FGF21 | Simple_mode | 3 | -0.039210389569321 | 0.0848605120897641 | 0.64404047955202 | 0.961548388112739 | 0.814-1.136 | 1.05415615337867 | 2 | 0.590327343356517 | -0.0110742811442077 | 0.696031931968264 | 99.1582112831081 | 79.230514290957 | 30.5124716553288 | 0.943350627833724 |
| HFrEFmeta | GCST90274788 | FGF21 | Weighted_median | 3 | -0.0343033635010871 | 0.0599551672056724 | 0.567220193052066 | 0.966278326593816 | 0.859-1.087 | 1.05415615337867 | 2 | 0.590327343356517 | -0.0110742811442077 | 0.696031931968264 | 99.1582112831081 | 79.230514290957 | 30.5124716553288 | 0.943350627833724 |
| HFrEFmeta | GCST90274788 | FGF21 | Weighted_mode | 3 | -0.0531385798526639 | 0.0696023078684104 | 0.445189092662477 | 0.948248595226001 | 0.827-1.087 | 1.05415615337867 | 2 | 0.590327343356517 | -0.0110742811442077 | 0.696031931968264 | 99.1582112831081 | 79.230514290957 | 30.5124716553288 | 0.943350627833724 |
| HFrEFmeta | GCST90274790 | FGF5 | Egger | 3 | 0.027009665434718 | 0.0658755445873507 | 0.681798240016323 | 1.02737773276791 | 0.903-1.169 | 2.50214556080453 | 2 | 0.286197604933164 | 0.0085814543064095 | 0.739337757147068 | 99.3311299667387 | 598.027828072021 | 33.1336513129144 | 0.394668690415527 |
| HFrEFmeta | GCST90274790 | FGF5 | IVW_FE | 3 | 0.0466630146278409 | 0.0194325580109699 | 0.0163378258671774 | 1.04776886679959 | 1.009-1.088 | 2.50214556080453 | 2 | 0.286197604933164 | 0.0085814543064095 | 0.739337757147068 | 99.3311299667387 | 598.027828072021 | 33.1336513129144 | 0.394668690415527 |
| HFrEFmeta | GCST90274790 | FGF5 | IVW_RE | 3 | 0.0466630146278409 | 0.0217355813476943 | 0.0318052919147966 | 1.04776886679959 | 1.004-1.093 | 2.50214556080453 | 2 | 0.286197604933164 | 0.0085814543064095 | 0.739337757147068 | 99.3311299667387 | 598.027828072021 | 33.1336513129144 | 0.394668690415527 |
| HFrEFmeta | GCST90274790 | FGF5 | Simple_mode | 3 | 0.025372486232894 | 0.0343331945931741 | 0.459902479784044 | 1.02569710742922 | 0.959-1.097 | 2.50214556080453 | 2 | 0.286197604933164 | 0.0085814543064095 | 0.739337757147068 | 99.3311299667387 | 598.027828072021 | 33.1336513129144 | 0.394668690415527 |
| HFrEFmeta | GCST90274790 | FGF5 | Weighted_median | 3 | 0.0427520703529504 | 0.0198716591605197 | 0.0314439156103978 | 1.04367910377912 | 1.004-1.085 | 2.50214556080453 | 2 | 0.286197604933164 | 0.0085814543064095 | 0.739337757147068 | 99.3311299667387 | 598.027828072021 | 33.1336513129144 | 0.394668690415527 |
| HFrEFmeta | GCST90274790 | FGF5 | Weighted_mode | 3 | 0.0422912459865794 | 0.0193503652978233 | 0.028848335520393 | 1.04319826181778 | 1.004-1.084 | 2.50214556080453 | 2 | 0.286197604933164 | 0.0085814543064095 | 0.739337757147068 | 99.3311299667387 | 598.027828072021 | 33.1336513129144 | 0.394668690415527 |
| HFrEFmeta | GCST90274791 | FLT3LG | Egger | 3 | -0.177512517506755 | 0.620067556662376 | 0.774664197048152 | 0.837350517729391 | 0.248-2.823 | 5.4285519685049 | 2 | 0.0662529037920834 | 0.0182691884535575 | 0.747798664829066 | 98.3875514790836 | 53.9002636506141 | 31.5861426596959 | 0.943350627833724 |
| HFrEFmeta | GCST90274791 | FLT3LG | IVW_FE | 3 | 0.0166686284255078 | 0.063413789245841 | 0.792662379960196 | 1.01680832511703 | 0.898-1.151 | 5.4285519685049 | 2 | 0.0662529037920834 | 0.0182691884535575 | 0.747798664829066 | 98.3875514790836 | 53.9002636506141 | 31.5861426596959 | 0.943350627833724 |
| HFrEFmeta | GCST90274791 | FLT3LG | IVW_RE | 3 | 0.0166686284255078 | 0.10447459757659 | 0.873237782525494 | 1.01680832511703 | 0.829-1.248 | 5.4285519685049 | 2 | 0.0662529037920834 | 0.0182691884535575 | 0.747798664829066 | 98.3875514790836 | 53.9002636506141 | 31.5861426596959 | 0.943350627833724 |
| HFrEFmeta | GCST90274791 | FLT3LG | Simple_mode | 3 | -0.0845664499352071 | 0.102708192206516 | 0.410299800125452 | 0.918910591798733 | 0.751-1.124 | 5.4285519685049 | 2 | 0.0662529037920834 | 0.0182691884535575 | 0.747798664829066 | 98.3875514790836 | 53.9002636506141 | 31.5861426596959 | 0.943350627833724 |
| HFrEFmeta | GCST90274791 | FLT3LG | Weighted_median | 3 | -0.0241809634690996 | 0.0784635830214439 | 0.757944822585573 | 0.976109053693668 | 0.837-1.138 | 5.4285519685049 | 2 | 0.0662529037920834 | 0.0182691884535575 | 0.747798664829066 | 98.3875514790836 | 53.9002636506141 | 31.5861426596959 | 0.943350627833724 |
| HFrEFmeta | GCST90274791 | FLT3LG | Weighted_mode | 3 | -0.0607645274686937 | 0.0873009956504221 | 0.486407062046134 | 0.941044803890899 | 0.793-1.117 | 5.4285519685049 | 2 | 0.0662529037920834 | 0.0182691884535575 | 0.747798664829066 | 98.3875514790836 | 53.9002636506141 | 31.5861426596959 | 0.943350627833724 |
| HFrEFmeta | GCST90274798 | IL12B | Egger | 8 | -0.0109342388187365 | 0.0340590882103616 | 0.748182099999613 | 0.989125322686301 | 0.925-1.057 | 7.73996065245272 | 7 | 0.356081508670056 | -0.0035208083567738 | 0.60501916981605 | 99.6313294071158 | 247.64236639246 | 31.6832529843894 | 0.786485638701694 |
| HFrEFmeta | GCST90274798 | IL12B | IVW_FE | 8 | -0.0237650642660469 | 0.0209991518936871 | 0.25775409130957 | 0.976515101102736 | 0.937-1.018 | 7.73996065245272 | 7 | 0.356081508670056 | -0.0035208083567738 | 0.60501916981605 | 99.6313294071158 | 247.64236639246 | 31.6832529843894 | 0.786485638701694 |
| HFrEFmeta | GCST90274798 | IL12B | IVW_RE | 8 | -0.0237650642660469 | 0.0220811715278627 | 0.281811344898013 | 0.976515101102736 | 0.935-1.020 | 7.73996065245272 | 7 | 0.356081508670056 | -0.0035208083567738 | 0.60501916981605 | 99.6313294071158 | 247.64236639246 | 31.6832529843894 | 0.786485638701694 |
| HFrEFmeta | GCST90274798 | IL12B | Simple_mode | 8 | -0.0483725476389611 | 0.0707773602691722 | 0.494324669803079 | 0.952778765470852 | 0.829-1.095 | 7.73996065245272 | 7 | 0.356081508670056 | -0.0035208083567738 | 0.60501916981605 | 99.6313294071158 | 247.64236639246 | 31.6832529843894 | 0.786485638701694 |
| HFrEFmeta | GCST90274798 | IL12B | Weighted_median | 8 | -0.0202758264008687 | 0.0228211312244388 | 0.374289495470088 | 0.97992834591799 | 0.937-1.025 | 7.73996065245272 | 7 | 0.356081508670056 | -0.0035208083567738 | 0.60501916981605 | 99.6313294071158 | 247.64236639246 | 31.6832529843894 | 0.786485638701694 |
| HFrEFmeta | GCST90274798 | IL12B | Weighted_mode | 8 | -0.0202052631262802 | 0.0241286057486438 | 0.402368495320324 | 0.979997495310615 | 0.935-1.027 | 7.73996065245272 | 7 | 0.356081508670056 | -0.0035208083567738 | 0.60501916981605 | 99.6313294071158 | 247.64236639246 | 31.6832529843894 | 0.786485638701694 |
| HFrEFmeta | GCST90274833 | KITLG | Egger | 8 | -0.0132559258346681 | 0.0830624577463943 | 0.873204168745191 | 0.986831547012422 | 0.839-1.161 | 10.8686731672283 | 7 | 0.1444509039357 | 0.0069350659790317 | 0.526254632393929 | 99.1252708549238 | 101.172954729819 | 33.5829750067186 | 0.786485638701694 |
| HFrEFmeta | GCST90274833 | KITLG | IVW_FE | 8 | 0.0329672111980127 | 0.0305006852713741 | 0.279755885772543 | 1.03351665091291 | 0.974-1.097 | 10.8686731672283 | 7 | 0.1444509039357 | 0.0069350659790317 | 0.526254632393929 | 99.1252708549238 | 101.172954729819 | 33.5829750067186 | 0.786485638701694 |
| HFrEFmeta | GCST90274833 | KITLG | IVW_RE | 8 | 0.0329672111980127 | 0.0380057092446918 | 0.385707620132456 | 1.03351665091291 | 0.959-1.113 | 10.8686731672283 | 7 | 0.1444509039357 | 0.0069350659790317 | 0.526254632393929 | 99.1252708549238 | 101.172954729819 | 33.5829750067186 | 0.786485638701694 |
| HFrEFmeta | GCST90274833 | KITLG | Simple_mode | 8 | -0.0215730259350299 | 0.0917103284384022 | 0.814030177043164 | 0.978658007443529 | 0.818-1.171 | 10.8686731672283 | 7 | 0.1444509039357 | 0.0069350659790317 | 0.526254632393929 | 99.1252708549238 | 101.172954729819 | 33.5829750067186 | 0.786485638701694 |
| HFrEFmeta | GCST90274833 | KITLG | Weighted_median | 8 | 0.0081572949957798 | 0.0412741824673272 | 0.843329284974752 | 1.00819065637778 | 0.930-1.093 | 10.8686731672283 | 7 | 0.1444509039357 | 0.0069350659790317 | 0.526254632393929 | 99.1252708549238 | 101.172954729819 | 33.5829750067186 | 0.786485638701694 |
| HFrEFmeta | GCST90274833 | KITLG | Weighted_mode | 8 | -0.0199533269775434 | 0.0434403866122546 | 0.6459996175026 | 0.980244423209081 | 0.900-1.067 | 10.8686731672283 | 7 | 0.1444509039357 | 0.0069350659790317 | 0.526254632393929 | 99.1252708549238 | 101.172954729819 | 33.5829750067186 | 0.786485638701694 |
| HFrEFmeta | GCST90274826 | MMP1 | Egger | 4 | 0.197506133711438 | 0.202472608553187 | 0.32932673929301 | 1.21836053801869 | 0.819-1.812 | 1.59660327878789 | 3 | 0.660160248525756 | -0.0242775336983742 | 0.265648083125551 | 98.1734012502986 | 42.4474991945637 | 31.2179390274628 | 0.943350627833724 |
| HFrEFmeta | GCST90274826 | MMP1 | IVW_FE | 4 | -0.017040982093596 | 0.0620186019815671 | 0.783491327024865 | 0.983103394174007 | 0.871-1.110 | 1.59660327878789 | 3 | 0.660160248525756 | -0.0242775336983742 | 0.265648083125551 | 98.1734012502986 | 42.4474991945637 | 31.2179390274628 | 0.943350627833724 |
| HFrEFmeta | GCST90274826 | MMP1 | IVW_RE | 4 | -0.017040982093596 | 0.0620186019815671 | 0.783491327024865 | 0.983103394174007 | 0.871-1.110 | 1.59660327878789 | 3 | 0.660160248525756 | -0.0242775336983742 | 0.265648083125551 | 98.1734012502986 | 42.4474991945637 | 31.2179390274628 | 0.943350627833724 |
| HFrEFmeta | GCST90274826 | MMP1 | Simple_mode | 4 | 0.0181539029139426 | 0.102253978301223 | 0.8590863103099 | 1.01831968669751 | 0.833-1.244 | 1.59660327878789 | 3 | 0.660160248525756 | -0.0242775336983742 | 0.265648083125551 | 98.1734012502986 | 42.4474991945637 | 31.2179390274628 | 0.943350627833724 |
| HFrEFmeta | GCST90274826 | MMP1 | Weighted_median | 4 | 0.0042538378344039 | 0.0741640595720197 | 0.954260709603161 | 1.00426289824518 | 0.868-1.161 | 1.59660327878789 | 3 | 0.660160248525756 | -0.0242775336983742 | 0.265648083125551 | 98.1734012502986 | 42.4474991945637 | 31.2179390274628 | 0.943350627833724 |
| HFrEFmeta | GCST90274826 | MMP1 | Weighted_mode | 4 | 0.0213374521909899 | 0.0824935571068097 | 0.795900683646942 | 1.02156672340819 | 0.869-1.201 | 1.59660327878789 | 3 | 0.660160248525756 | -0.0242775336983742 | 0.265648083125551 | 98.1734012502986 | 42.4474991945637 | 31.2179390274628 | 0.943350627833724 |
| HFrEFmeta | GCST90274831 | OSM | Egger | 3 | -0.346991871713306 | 0.298300705326187 | 0.244736820217414 | 0.706811073397444 | 0.394-1.268 | 1.45564318117183 | 2 | 0.482959929443438 | 0.0410555182499186 | 0.260050503677932 | 98.2766949873406 | 58.3030393237461 | 30.1061922644664 | 0.943350627833724 |
| HFrEFmeta | GCST90274831 | OSM | IVW_FE | 3 | -0.0183456803286348 | 0.0619356480897767 | 0.767073139962985 | 0.981821577284714 | 0.870-1.109 | 1.45564318117183 | 2 | 0.482959929443438 | 0.0410555182499186 | 0.260050503677932 | 98.2766949873406 | 58.3030393237461 | 30.1061922644664 | 0.943350627833724 |
| HFrEFmeta | GCST90274831 | OSM | IVW_RE | 3 | -0.0183456803286348 | 0.0619356480897767 | 0.767073139962985 | 0.981821577284714 | 0.870-1.109 | 1.45564318117183 | 2 | 0.482959929443438 | 0.0410555182499186 | 0.260050503677932 | 98.2766949873406 | 58.3030393237461 | 30.1061922644664 | 0.943350627833724 |
| HFrEFmeta | GCST90274831 | OSM | Simple_mode | 3 | 0.0209831915227784 | 0.0962800810660307 | 0.827476583687978 | 1.0212048865942 | 0.846-1.233 | 1.45564318117183 | 2 | 0.482959929443438 | 0.0410555182499186 | 0.260050503677932 | 98.2766949873406 | 58.3030393237461 | 30.1061922644664 | 0.943350627833724 |
| HFrEFmeta | GCST90274831 | OSM | Weighted_median | 3 | -0.017820828753319 | 0.0718338510255095 | 0.804069418588044 | 0.982337023140683 | 0.853-1.131 | 1.45564318117183 | 2 | 0.482959929443438 | 0.0410555182499186 | 0.260050503677932 | 98.2766949873406 | 58.3030393237461 | 30.1061922644664 | 0.943350627833724 |
| HFrEFmeta | GCST90274831 | OSM | Weighted_mode | 3 | -0.0108010466113312 | 0.0921015732643306 | 0.906643558414609 | 0.989257075245442 | 0.826-1.185 | 1.45564318117183 | 2 | 0.482959929443438 | 0.0410555182499186 | 0.260050503677932 | 98.2766949873406 | 58.3030393237461 | 30.1061922644664 | 0.943350627833724 |
| HFrEFmeta | GCST90274847 | PLAU | Egger | 4 | -0.935539887904792 | 0.919148805250904 | 0.308757377146261 | 0.392373970376088 | 0.065-2.377 | 1.06294990144469 | 3 | 0.786024799650958 | 0.0843848942175309 | 0.324528632941894 | 0 | 55.1319056512752 | 40.4527603101732 | 0.943350627833724 |
| HFrEFmeta | GCST90274847 | PLAU | IVW_FE | 4 | -0.0318316634224097 | 0.0584365129772206 | 0.585944623269606 | 0.968669630885753 | 0.864-1.086 | 1.06294990144469 | 3 | 0.786024799650958 | 0.0843848942175309 | 0.324528632941894 | 0 | 55.1319056512752 | 40.4527603101732 | 0.943350627833724 |
| HFrEFmeta | GCST90274847 | PLAU | IVW_RE | 4 | -0.0318316634224097 | 0.0584365129772206 | 0.585944623269606 | 0.968669630885753 | 0.864-1.086 | 1.06294990144469 | 3 | 0.786024799650958 | 0.0843848942175309 | 0.324528632941894 | 0 | 55.1319056512752 | 40.4527603101732 | 0.943350627833724 |
| HFrEFmeta | GCST90274847 | PLAU | Simple_mode | 4 | -0.0487684357809895 | 0.0899226051798646 | 0.587585759428798 | 0.952401646309053 | 0.799-1.136 | 1.06294990144469 | 3 | 0.786024799650958 | 0.0843848942175309 | 0.324528632941894 | 0 | 55.1319056512752 | 40.4527603101732 | 0.943350627833724 |
| HFrEFmeta | GCST90274847 | PLAU | Weighted_median | 4 | -0.0343579689063254 | 0.0676326571314288 | 0.611447338586281 | 0.966225564014793 | 0.846-1.103 | 1.06294990144469 | 3 | 0.786024799650958 | 0.0843848942175309 | 0.324528632941894 | 0 | 55.1319056512752 | 40.4527603101732 | 0.943350627833724 |
| HFrEFmeta | GCST90274847 | PLAU | Weighted_mode | 4 | -0.0451866663912211 | 0.0878982222064312 | 0.607196470838232 | 0.955819045887665 | 0.805-1.136 | 1.06294990144469 | 3 | 0.786024799650958 | 0.0843848942175309 | 0.324528632941894 | 0 | 55.1319056512752 | 40.4527603101732 | 0.943350627833724 |
| HFrEFmeta | GCST90274835 | SLAMF1 | Egger | 4 | -0.0523367669893974 | 0.105726111174621 | 0.620584484424272 | 0.949009218045057 | 0.771-1.168 | 2.35294125425618 | 3 | 0.50245470043215 | 0.0105234413106908 | 0.420575857399677 | 99.0415260905777 | 79.895593326166 | 35.1479591836735 | 0.943350627833724 |
| HFrEFmeta | GCST90274835 | SLAMF1 | IVW_FE | 4 | 0.0231021686207329 | 0.0490418634514689 | 0.637590485543836 | 1.02337109061903 | 0.930-1.127 | 2.35294125425618 | 3 | 0.50245470043215 | 0.0105234413106908 | 0.420575857399677 | 99.0415260905777 | 79.895593326166 | 35.1479591836735 | 0.943350627833724 |
| HFrEFmeta | GCST90274835 | SLAMF1 | IVW_RE | 4 | 0.0231021686207329 | 0.0490418634514689 | 0.637590485543836 | 1.02337109061903 | 0.930-1.127 | 2.35294125425618 | 3 | 0.50245470043215 | 0.0105234413106908 | 0.420575857399677 | 99.0415260905777 | 79.895593326166 | 35.1479591836735 | 0.943350627833724 |
| HFrEFmeta | GCST90274835 | SLAMF1 | Simple_mode | 4 | -0.0079575869811881 | 0.0913720325692108 | 0.930600003042306 | 0.992073990797605 | 0.829-1.187 | 2.35294125425618 | 3 | 0.50245470043215 | 0.0105234413106908 | 0.420575857399677 | 99.0415260905777 | 79.895593326166 | 35.1479591836735 | 0.943350627833724 |
| HFrEFmeta | GCST90274835 | SLAMF1 | Weighted_median | 4 | 0.0057660608282787 | 0.0547484965977819 | 0.916122630257454 | 1.00578271655427 | 0.903-1.120 | 2.35294125425618 | 3 | 0.50245470043215 | 0.0105234413106908 | 0.420575857399677 | 99.0415260905777 | 79.895593326166 | 35.1479591836735 | 0.943350627833724 |
| HFrEFmeta | GCST90274835 | SLAMF1 | Weighted_mode | 4 | -0.0154232703642106 | 0.0574702261470725 | 0.788414719839268 | 0.984695059146394 | 0.880-1.102 | 2.35294125425618 | 3 | 0.50245470043215 | 0.0105234413106908 | 0.420575857399677 | 99.0415260905777 | 79.895593326166 | 35.1479591836735 | 0.943350627833724 |
| HFrEFmeta | GCST90274836 | SULT1A1 | Egger | 3 | 0.0477056947231606 | 0.192745841416459 | 0.804516879452756 | 1.04886192429712 | 0.719-1.530 | 2.18598168848561 | 2 | 0.335212424797515 | -0.0101757528159743 | 0.736014330152636 | 93.1349005594006 | 125.464550072996 | 29.8173476454294 | 0.943350627833724 |
| HFrEFmeta | GCST90274836 | SULT1A1 | IVW_FE | 3 | -0.0147078862388361 | 0.0382931791711655 | 0.700914470969336 | 0.985399746391023 | 0.914-1.062 | 2.18598168848561 | 2 | 0.335212424797515 | -0.0101757528159743 | 0.736014330152636 | 93.1349005594006 | 125.464550072996 | 29.8173476454294 | 0.943350627833724 |
| HFrEFmeta | GCST90274836 | SULT1A1 | IVW_RE | 3 | -0.0147078862388361 | 0.0400340646129742 | 0.713332391390955 | 0.985399746391023 | 0.911-1.066 | 2.18598168848561 | 2 | 0.335212424797515 | -0.0101757528159743 | 0.736014330152636 | 93.1349005594006 | 125.464550072996 | 29.8173476454294 | 0.943350627833724 |
| HFrEFmeta | GCST90274836 | SULT1A1 | Simple_mode | 3 | -0.057866847442024 | 0.0728244872931698 | 0.42684214463999 | 0.943775605206775 | 0.818-1.089 | 2.18598168848561 | 2 | 0.335212424797515 | -0.0101757528159743 | 0.736014330152636 | 93.1349005594006 | 125.464550072996 | 29.8173476454294 | 0.943350627833724 |
| HFrEFmeta | GCST90274836 | SULT1A1 | Weighted_median | 3 | -0.0343868102106286 | 0.0450289993679513 | 0.445070352869978 | 0.966197697211136 | 0.885-1.055 | 2.18598168848561 | 2 | 0.335212424797515 | -0.0101757528159743 | 0.736014330152636 | 93.1349005594006 | 125.464550072996 | 29.8173476454294 | 0.943350627833724 |
| HFrEFmeta | GCST90274836 | SULT1A1 | Weighted_mode | 3 | 0.0420106600306149 | 0.0553543087881986 | 0.447887791179477 | 1.04290559609709 | 0.936-1.162 | 2.18598168848561 | 2 | 0.335212424797515 | -0.0101757528159743 | 0.736014330152636 | 93.1349005594006 | 125.464550072996 | 29.8173476454294 | 0.943350627833724 |
| HFrEFmeta | GCST90274843 | TNFSF10 | Egger | 3 | -0.0839048044195492 | 0.121029831953023 | 0.488148147050826 | 0.9195187860534 | 0.725-1.166 | 4.52819430010614 | 2 | 0.103923819812615 | 0.0160919746641238 | 0.337357746016478 | 98.155433330319 | 101.797601117176 | 30.8119074978455 | 0.943350627833724 |
| HFrEFmeta | GCST90274843 | TNFSF10 | IVW_FE | 3 | 0.0092877346672258 | 0.0470188379676859 | 0.843411083157354 | 1.00933099951526 | 0.920-1.107 | 4.52819430010614 | 2 | 0.103923819812615 | 0.0160919746641238 | 0.337357746016478 | 98.155433330319 | 101.797601117176 | 30.8119074978455 | 0.943350627833724 |
| HFrEFmeta | GCST90274843 | TNFSF10 | IVW_RE | 3 | 0.0092877346672258 | 0.070748855827402 | 0.895555770612828 | 1.00933099951526 | 0.879-1.159 | 4.52819430010614 | 2 | 0.103923819812615 | 0.0160919746641238 | 0.337357746016478 | 98.155433330319 | 101.797601117176 | 30.8119074978455 | 0.943350627833724 |
| HFrEFmeta | GCST90274843 | TNFSF10 | Simple_mode | 3 | -0.0228864393762092 | 0.0714960548862544 | 0.748886670893409 | 0.977373468612176 | 0.850-1.124 | 4.52819430010614 | 2 | 0.103923819812615 | 0.0160919746641238 | 0.337357746016478 | 98.155433330319 | 101.797601117176 | 30.8119074978455 | 0.943350627833724 |
| HFrEFmeta | GCST90274843 | TNFSF10 | Weighted_median | 3 | -0.0221959196568457 | 0.0504974090679542 | 0.660266166772501 | 0.978048597333457 | 0.886-1.080 | 4.52819430010614 | 2 | 0.103923819812615 | 0.0160919746641238 | 0.337357746016478 | 98.155433330319 | 101.797601117176 | 30.8119074978455 | 0.943350627833724 |
| HFrEFmeta | GCST90274843 | TNFSF10 | Weighted_mode | 3 | -0.022177193147441 | 0.0480478552609369 | 0.644393524993129 | 0.978066912941206 | 0.890-1.075 | 4.52819430010614 | 2 | 0.103923819812615 | 0.0160919746641238 | 0.337357746016478 | 98.155433330319 | 101.797601117176 | 30.8119074978455 | 0.943350627833724 |
| HFrEFmeta | GCST90274844 | TNFSF11 | Egger | 3 | 0.425639223896982 | 0.247258701605994 | 0.0851723277021055 | 1.53056848297964 | 0.943-2.485 | 3.24447951522787 | 2 | 0.197455949975985 | -0.0495972195051462 | 0.126801299341121 | 99.3807221961648 | 125.860629074053 | 87.4869946492271 | 0.786485638701694 |
| HFrEFmeta | GCST90274844 | TNFSF11 | IVW_FE | 3 | 0.054201971816351 | 0.0442210164617914 | 0.220309275214859 | 1.05569780182675 | 0.968-1.151 | 3.24447951522787 | 2 | 0.197455949975985 | -0.0495972195051462 | 0.126801299341121 | 99.3807221961648 | 125.860629074053 | 87.4869946492271 | 0.786485638701694 |
| HFrEFmeta | GCST90274844 | TNFSF11 | IVW_RE | 3 | 0.054201971816351 | 0.0563230599594897 | 0.335878500862933 | 1.05569780182675 | 0.945-1.179 | 3.24447951522787 | 2 | 0.197455949975985 | -0.0495972195051462 | 0.126801299341121 | 99.3807221961648 | 125.860629074053 | 87.4869946492271 | 0.786485638701694 |
| HFrEFmeta | GCST90274844 | TNFSF11 | Simple_mode | 3 | 0.0901610373184597 | 0.07443956800522 | 0.225819624677316 | 1.09435050078617 | 0.946-1.266 | 3.24447951522787 | 2 | 0.197455949975985 | -0.0495972195051462 | 0.126801299341121 | 99.3807221961648 | 125.860629074053 | 87.4869946492271 | 0.786485638701694 |
| HFrEFmeta | GCST90274844 | TNFSF11 | Weighted_median | 3 | 0.0835054989638095 | 0.0525153437846202 | 0.111808614729158 | 1.08709119315157 | 0.981-1.205 | 3.24447951522787 | 2 | 0.197455949975985 | -0.0495972195051462 | 0.126801299341121 | 99.3807221961648 | 125.860629074053 | 87.4869946492271 | 0.786485638701694 |
| HFrEFmeta | GCST90274844 | TNFSF11 | Weighted_mode | 3 | 0.0986734834931443 | 0.0539146094459629 | 0.0672229065953723 | 1.10370586253493 | 0.993-1.227 | 3.24447951522787 | 2 | 0.197455949975985 | -0.0495972195051462 | 0.126801299341121 | 99.3807221961648 | 125.860629074053 | 87.4869946492271 | 0.786485638701694 |
| HFrEFmeta | GCST90274846 | TNFSF12 | Egger | 3 | -0.151534141826526 | 1.18570212872761 | 0.898306309111896 | 0.859388540677568 | 0.084-8.780 | 17.0501294732861 | 2 | 0.0001984318708513 | -0.0024150740019034 | 0.983509869562804 | 75.3541299716556 | 50.6837419398549 | 30.647296 | 0.786485638701694 |
| HFrEFmeta | GCST90274846 | TNFSF12 | IVW_FE | 3 | -0.175401175007314 | 0.0652088548261654 | 0.0071486977640544 | 0.839120319135416 | 0.738-0.954 | 17.0501294732861 | 2 | 0.0001984318708513 | -0.0024150740019034 | 0.983509869562804 | 75.3541299716556 | 50.6837419398549 | 30.647296 | 0.786485638701694 |
| HFrEFmeta | GCST90274846 | TNFSF12 | IVW_RE | 3 | -0.175401175007314 | 0.190394946091792 | 0.356920382636429 | 0.839120319135416 | 0.578-1.219 | 17.0501294732861 | 2 | 0.0001984318708513 | -0.0024150740019034 | 0.983509869562804 | 75.3541299716556 | 50.6837419398549 | 30.647296 | 0.786485638701694 |
| HFrEFmeta | GCST90274846 | TNFSF12 | Simple_mode | 3 | -0.0442673285652791 | 0.172937167022681 | 0.797971314700835 | 0.956698170535658 | 0.682-1.343 | 17.0501294732861 | 2 | 0.0001984318708513 | -0.0024150740019034 | 0.983509869562804 | 75.3541299716556 | 50.6837419398549 | 30.647296 | 0.786485638701694 |
| HFrEFmeta | GCST90274846 | TNFSF12 | Weighted_median | 3 | -0.107212763936074 | 0.121183461104499 | 0.376310638817188 | 0.898334519467466 | 0.708-1.139 | 17.0501294732861 | 2 | 0.0001984318708513 | -0.0024150740019034 | 0.983509869562804 | 75.3541299716556 | 50.6837419398549 | 30.647296 | 0.786485638701694 |
| HFrEFmeta | GCST90274846 | TNFSF12 | Weighted_mode | 3 | 0.0080707108847027 | 0.138249796683737 | 0.953447744288631 | 1.008103366865 | 0.769-1.322 | 17.0501294732861 | 2 | 0.0001984318708513 | -0.0024150740019034 | 0.983509869562804 | 75.3541299716556 | 50.6837419398549 | 30.647296 | 0.786485638701694 |

| outcome | gcst | gene | method | n_iv | beta | se | p | OR | OR_95CI | Q | Q_df | Q_p | egger_intercept | egger_intercept_p | I2_GX | mean_F | min_F | FDR |
|---|---|---|---|---|---|---|---|---|---|---|---|---|---|---|---|---|---|---|
| HFpEFmeta | GCST90274759 | ADA | Egger | 5 | -0.110657642816122 | 0.117251855123946 | 0.345292165797041 | 0.895245190092031 | 0.711-1.127 | 6.51843600109253 | 4 | 0.163632466328293 | 0.0248001586975456 | 0.0409477888516507 | 96.9712819413922 | 47.5149072720538 | 19.8512971476825 | 0.793500586116138 |
| HFpEFmeta | GCST90274759 | ADA | IVW_FE | 5 | 0.104479171001093 | 0.0516765723245284 | 0.0431980636189011 | 1.11013227068155 | 1.003-1.228 | 6.51843600109253 | 4 | 0.163632466328293 | 0.0248001586975456 | 0.0409477888516507 | 96.9712819413922 | 47.5149072720538 | 19.8512971476825 | 0.793500586116138 |
| HFpEFmeta | GCST90274759 | ADA | IVW_RE | 5 | 0.104479171001093 | 0.0659683173580133 | 0.113244243020366 | 1.11013227068155 | 0.975-1.263 | 6.51843600109253 | 4 | 0.163632466328293 | 0.0248001586975456 | 0.0409477888516507 | 96.9712819413922 | 47.5149072720538 | 19.8512971476825 | 0.793500586116138 |
| HFpEFmeta | GCST90274759 | ADA | Simple_mode | 5 | 0.146879592349426 | 0.118424182546134 | 0.214870450931315 | 1.15821449674721 | 0.918-1.461 | 6.51843600109253 | 4 | 0.163632466328293 | 0.0248001586975456 | 0.0409477888516507 | 96.9712819413922 | 47.5149072720538 | 19.8512971476825 | 0.793500586116138 |
| HFpEFmeta | GCST90274759 | ADA | Weighted_median | 5 | 0.0617246310819831 | 0.0596406360938888 | 0.300695748949073 | 1.06366940290374 | 0.946-1.196 | 6.51843600109253 | 4 | 0.163632466328293 | 0.0248001586975456 | 0.0409477888516507 | 96.9712819413922 | 47.5149072720538 | 19.8512971476825 | 0.793500586116138 |
| HFpEFmeta | GCST90274759 | ADA | Weighted_mode | 5 | 0.0443655700901124 | 0.0592052363990745 | 0.453644994468057 | 1.0453644390171 | 0.931-1.174 | 6.51843600109253 | 4 | 0.163632466328293 | 0.0248001586975456 | 0.0409477888516507 | 96.9712819413922 | 47.5149072720538 | 19.8512971476825 | 0.793500586116138 |
| HFpEFmeta | GCST90274760 | ARTN | Egger | 14 | 0.183834670013079 | 0.14181454029797 | 0.194870979484906 | 1.20181711026304 | 0.910-1.587 | 25.4251186335109 | 13 | 0.0202855031870624 | -0.0176130320627298 | 0.178727039180742 | 95.6775184485283 | 21.6411293552155 | 19.6304113916806 | 0.982865559987366 |
| HFpEFmeta | GCST90274760 | ARTN | IVW_FE | 14 | 0.0065643267182172 | 0.0385199435599616 | 0.864684786185416 | 1.00658591913154 | 0.933-1.086 | 25.4251186335109 | 13 | 0.0202855031870624 | -0.0176130320627298 | 0.178727039180742 | 95.6775184485283 | 21.6411293552155 | 19.6304113916806 | 0.982865559987366 |
| HFpEFmeta | GCST90274760 | ARTN | IVW_RE | 14 | 0.0065643267182172 | 0.0538698120081796 | 0.903013549310339 | 1.00658591913154 | 0.906-1.119 | 25.4251186335109 | 13 | 0.0202855031870624 | -0.0176130320627298 | 0.178727039180742 | 95.6775184485283 | 21.6411293552155 | 19.6304113916806 | 0.982865559987366 |
| HFpEFmeta | GCST90274760 | ARTN | Simple_mode | 14 | 0.0847098147125774 | 0.134297540484364 | 0.528196009712261 | 1.08840118285812 | 0.837-1.416 | 25.4251186335109 | 13 | 0.0202855031870624 | -0.0176130320627298 | 0.178727039180742 | 95.6775184485283 | 21.6411293552155 | 19.6304113916806 | 0.982865559987366 |
| HFpEFmeta | GCST90274760 | ARTN | Weighted_median | 14 | 0.0640972528442817 | 0.0609866290261846 | 0.29325628737763 | 1.06619608432133 | 0.946-1.202 | 25.4251186335109 | 13 | 0.0202855031870624 | -0.0176130320627298 | 0.178727039180742 | 95.6775184485283 | 21.6411293552155 | 19.6304113916806 | 0.982865559987366 |
| HFpEFmeta | GCST90274760 | ARTN | Weighted_mode | 14 | 0.104793842895237 | 0.131701947750408 | 0.426212593376321 | 1.11048165307344 | 0.858-1.438 | 25.4251186335109 | 13 | 0.0202855031870624 | -0.0176130320627298 | 0.178727039180742 | 95.6775184485283 | 21.6411293552155 | 19.6304113916806 | 0.982865559987366 |
| HFpEFmeta | GCST90274761 | AXIN1 | Egger | 4 | 0.262494240178956 | 0.299425836206196 | 0.380672089284158 | 1.30016897940628 | 0.723-2.338 | 2.50607374797155 | 3 | 0.474194421047129 | -0.0154240112716909 | 0.55088895780113 | 95.8286166238127 | 21.4448386560193 | 19.5613260663934 | 0.793500586116138 |
| HFpEFmeta | GCST90274761 | AXIN1 | IVW_FE | 4 | 0.0892212922527267 | 0.0702859625079303 | 0.204296958034162 | 1.09332257337338 | 0.953-1.255 | 2.50607374797155 | 3 | 0.474194421047129 | -0.0154240112716909 | 0.55088895780113 | 95.8286166238127 | 21.4448386560193 | 19.5613260663934 | 0.793500586116138 |
| HFpEFmeta | GCST90274761 | AXIN1 | IVW_RE | 4 | 0.0892212922527267 | 0.0702859625079303 | 0.204296958034162 | 1.09332257337338 | 0.953-1.255 | 2.50607374797155 | 3 | 0.474194421047129 | -0.0154240112716909 | 0.55088895780113 | 95.8286166238127 | 21.4448386560193 | 19.5613260663934 | 0.793500586116138 |
| HFpEFmeta | GCST90274761 | AXIN1 | Simple_mode | 4 | 0.147193171960437 | 0.116866060097174 | 0.207848649654086 | 1.15857774614939 | 0.921-1.457 | 2.50607374797155 | 3 | 0.474194421047129 | -0.0154240112716909 | 0.55088895780113 | 95.8286166238127 | 21.4448386560193 | 19.5613260663934 | 0.793500586116138 |
| HFpEFmeta | GCST90274761 | AXIN1 | Weighted_median | 4 | 0.147665331270423 | 0.0906912509567709 | 0.103478192555407 | 1.15912490858233 | 0.970-1.385 | 2.50607374797155 | 3 | 0.474194421047129 | -0.0154240112716909 | 0.55088895780113 | 95.8286166238127 | 21.4448386560193 | 19.5613260663934 | 0.793500586116138 |
| HFpEFmeta | GCST90274761 | AXIN1 | Weighted_mode | 4 | 0.152104518290889 | 0.0983639400506728 | 0.122021437810456 | 1.16428191882925 | 0.960-1.412 | 2.50607374797155 | 3 | 0.474194421047129 | -0.0154240112716909 | 0.55088895780113 | 95.8286166238127 | 21.4448386560193 | 19.5613260663934 | 0.793500586116138 |
| HFpEFmeta | GCST90274763 | CASP8 | Egger | 9 | -0.270790943465949 | 0.291029833177597 | 0.352134165889923 | 0.762775943032713 | 0.431-1.349 | 6.17182725985971 | 8 | 0.627991422906842 | 0.0148581947156127 | 0.47500517339232 | 95.0140524848726 | 21.2538369968349 | 19.7960512497375 | 0.793500586116138 |
| HFpEFmeta | GCST90274763 | CASP8 | IVW_FE | 9 | -0.0671304725833955 | 0.0584721148153839 | 0.250936902177469 | 0.935073191962491 | 0.834-1.049 | 6.17182725985971 | 8 | 0.627991422906842 | 0.0148581947156127 | 0.47500517339232 | 95.0140524848726 | 21.2538369968349 | 19.7960512497375 | 0.793500586116138 |
| HFpEFmeta | GCST90274763 | CASP8 | IVW_RE | 9 | -0.0671304725833955 | 0.0584721148153839 | 0.250936902177469 | 0.935073191962491 | 0.834-1.049 | 6.17182725985971 | 8 | 0.627991422906842 | 0.0148581947156127 | 0.47500517339232 | 95.0140524848726 | 21.2538369968349 | 19.7960512497375 | 0.793500586116138 |
| HFpEFmeta | GCST90274763 | CASP8 | Simple_mode | 9 | -0.014483463027143 | 0.119895605315385 | 0.903848961855699 | 0.985620917783978 | 0.779-1.247 | 6.17182725985971 | 8 | 0.627991422906842 | 0.0148581947156127 | 0.47500517339232 | 95.0140524848726 | 21.2538369968349 | 19.7960512497375 | 0.793500586116138 |
| HFpEFmeta | GCST90274763 | CASP8 | Weighted_median | 9 | -0.0378329952866222 | 0.078643983903502 | 0.630469153190277 | 0.962873731916014 | 0.825-1.123 | 6.17182725985971 | 8 | 0.627991422906842 | 0.0148581947156127 | 0.47500517339232 | 95.0140524848726 | 21.2538369968349 | 19.7960512497375 | 0.793500586116138 |
| HFpEFmeta | GCST90274763 | CASP8 | Weighted_mode | 9 | -0.0093740120488973 | 0.11989962676466 | 0.937683151206097 | 0.990669787037486 | 0.783-1.253 | 6.17182725985971 | 8 | 0.627991422906842 | 0.0148581947156127 | 0.47500517339232 | 95.0140524848726 | 21.2538369968349 | 19.7960512497375 | 0.793500586116138 |
| HFpEFmeta | GCST90274764 | CCL11 | Egger | 11 | -0.207526576590052 | 0.175941090396408 | 0.238189952456688 | 0.812591645571079 | 0.576-1.147 | 8.92448798675749 | 10 | 0.539284668282372 | 0.0212763270489506 | 0.161346416097422 | 96.4217615359632 | 26.4288822621784 | 19.642624 | 0.921008909087948 |
| HFpEFmeta | GCST90274764 | CCL11 | IVW_FE | 11 | 0.0300203839722899 | 0.0467771838302186 | 0.521019883613493 | 1.03047553892426 | 0.940-1.129 | 8.92448798675749 | 10 | 0.539284668282372 | 0.0212763270489506 | 0.161346416097422 | 96.4217615359632 | 26.4288822621784 | 19.642624 | 0.921008909087948 |
| HFpEFmeta | GCST90274764 | CCL11 | IVW_RE | 11 | 0.0300203839722899 | 0.0467771838302186 | 0.521019883613493 | 1.03047553892426 | 0.940-1.129 | 8.92448798675749 | 10 | 0.539284668282372 | 0.0212763270489506 | 0.161346416097422 | 96.4217615359632 | 26.4288822621784 | 19.642624 | 0.921008909087948 |
| HFpEFmeta | GCST90274764 | CCL11 | Simple_mode | 11 | -0.0563796610482647 | 0.111376240152142 | 0.612709900421848 | 0.945180219648458 | 0.760-1.176 | 8.92448798675749 | 10 | 0.539284668282372 | 0.0212763270489506 | 0.161346416097422 | 96.4217615359632 | 26.4288822621784 | 19.642624 | 0.921008909087948 |
| HFpEFmeta | GCST90274764 | CCL11 | Weighted_median | 11 | -0.0042448235864128 | 0.0638941266632794 | 0.947031290442431 | 0.995764172943165 | 0.879-1.129 | 8.92448798675749 | 10 | 0.539284668282372 | 0.0212763270489506 | 0.161346416097422 | 96.4217615359632 | 26.4288822621784 | 19.642624 | 0.921008909087948 |
| HFpEFmeta | GCST90274764 | CCL11 | Weighted_mode | 11 | -0.0402713766458962 | 0.105868885475447 | 0.703656558419468 | 0.960528738712519 | 0.781-1.182 | 8.92448798675749 | 10 | 0.539284668282372 | 0.0212763270489506 | 0.161346416097422 | 96.4217615359632 | 26.4288822621784 | 19.642624 | 0.921008909087948 |
| HFpEFmeta | GCST90274824 | CCL13 | Egger | 14 | -0.0383434720165812 | 0.0481436886704873 | 0.425777391256839 | 0.962382332716581 | 0.876-1.058 | 6.73312712526392 | 13 | 0.915375719740902 | 0.0065224182728893 | 0.271494208727136 | 98.3392804436254 | 66.4025968374256 | 19.7185681451416 | 0.982865559987366 |
| HFpEFmeta | GCST90274824 | CCL13 | IVW_FE | 14 | 0.0060563617031203 | 0.0262202501114666 | 0.817330092746561 | 1.00607473854186 | 0.956-1.059 | 6.73312712526392 | 13 | 0.915375719740902 | 0.0065224182728893 | 0.271494208727136 | 98.3392804436254 | 66.4025968374256 | 19.7185681451416 | 0.982865559987366 |
| HFpEFmeta | GCST90274824 | CCL13 | IVW_RE | 14 | 0.0060563617031203 | 0.0262202501114666 | 0.817330092746561 | 1.00607473854186 | 0.956-1.059 | 6.73312712526392 | 13 | 0.915375719740902 | 0.0065224182728893 | 0.271494208727136 | 98.3392804436254 | 66.4025968374256 | 19.7185681451416 | 0.982865559987366 |
| HFpEFmeta | GCST90274824 | CCL13 | Simple_mode | 14 | -0.0045982955509201 | 0.047322594640436 | 0.922592079338163 | 0.995412260424038 | 0.907-1.092 | 6.73312712526392 | 13 | 0.915375719740902 | 0.0065224182728893 | 0.271494208727136 | 98.3392804436254 | 66.4025968374256 | 19.7185681451416 | 0.982865559987366 |
| HFpEFmeta | GCST90274824 | CCL13 | Weighted_median | 14 | -0.0032751531880699 | 0.0330978709844907 | 0.921175118204727 | 0.996730204275698 | 0.934-1.064 | 6.73312712526392 | 13 | 0.915375719740902 | 0.0065224182728893 | 0.271494208727136 | 98.3392804436254 | 66.4025968374256 | 19.7185681451416 | 0.982865559987366 |
| HFpEFmeta | GCST90274824 | CCL13 | Weighted_mode | 14 | -0.0074053383251643 | 0.0353074021188893 | 0.833871404502896 | 0.992622013634208 | 0.926-1.064 | 6.73312712526392 | 13 | 0.915375719740902 | 0.0065224182728893 | 0.271494208727136 | 98.3392804436254 | 66.4025968374256 | 19.7185681451416 | 0.982865559987366 |
| HFpEFmeta | GCST90274765 | CCL19 | Egger | 17 | 0.0185955858788136 | 0.040862646777763 | 0.649054985460879 | 1.0187695604994 | 0.940-1.104 | 10.1699789138138 | 16 | 0.857602046651049 | -0.0058844903664511 | 0.203295077342028 | 98.1082587414829 | 49.8148378431819 | 19.7910913872452 | 0.919255199544055 |
| HFpEFmeta | GCST90274765 | CCL19 | IVW_FE | 17 | -0.0217022553001022 | 0.0258154254852669 | 0.400532797727224 | 0.978531544262158 | 0.930-1.029 | 10.1699789138138 | 16 | 0.857602046651049 | -0.0058844903664511 | 0.203295077342028 | 98.1082587414829 | 49.8148378431819 | 19.7910913872452 | 0.919255199544055 |
| HFpEFmeta | GCST90274765 | CCL19 | IVW_RE | 17 | -0.0217022553001022 | 0.0258154254852669 | 0.400532797727224 | 0.978531544262158 | 0.930-1.029 | 10.1699789138138 | 16 | 0.857602046651049 | -0.0058844903664511 | 0.203295077342028 | 98.1082587414829 | 49.8148378431819 | 19.7910913872452 | 0.919255199544055 |
| HFpEFmeta | GCST90274765 | CCL19 | Simple_mode | 17 | -0.0086977731019896 | 0.0615811530877115 | 0.887679692615663 | 0.991339943098281 | 0.879-1.119 | 10.1699789138138 | 16 | 0.857602046651049 | -0.0058844903664511 | 0.203295077342028 | 98.1082587414829 | 49.8148378431819 | 19.7910913872452 | 0.919255199544055 |
| HFpEFmeta | GCST90274765 | CCL19 | Weighted_median | 17 | 0.0034080084893473 | 0.0348762045328921 | 0.922156779069302 | 1.00341382235297 | 0.937-1.074 | 10.1699789138138 | 16 | 0.857602046651049 | -0.0058844903664511 | 0.203295077342028 | 98.1082587414829 | 49.8148378431819 | 19.7910913872452 | 0.919255199544055 |
| HFpEFmeta | GCST90274765 | CCL19 | Weighted_mode | 17 | 0.0074916681782873 | 0.034855782490832 | 0.829819325865497 | 1.00751980093421 | 0.941-1.079 | 10.1699789138138 | 16 | 0.857602046651049 | -0.0058844903664511 | 0.203295077342028 | 98.1082587414829 | 49.8148378431819 | 19.7910913872452 | 0.919255199544055 |
| HFpEFmeta | GCST90274821 | CCL2 | Egger | 13 | -0.0007961827671547 | 0.0557125595123414 | 0.988597897485489 | 0.999204134102244 | 0.896-1.114 | 12.7541157830848 | 12 | 0.3871630848178 | -0.0023668048632521 | 0.732535914060713 | 97.6844566865447 | 55.7372073284797 | 19.598030551698 | 0.932475391951415 |
| HFpEFmeta | GCST90274821 | CCL2 | IVW_FE | 13 | -0.0167936047709289 | 0.0282057507335136 | 0.55157847626812 | 0.983346621742815 | 0.930-1.039 | 12.7541157830848 | 12 | 0.3871630848178 | -0.0023668048632521 | 0.732535914060713 | 97.6844566865447 | 55.7372073284797 | 19.598030551698 | 0.932475391951415 |
| HFpEFmeta | GCST90274821 | CCL2 | IVW_RE | 13 | -0.0167936047709289 | 0.0290785146120512 | 0.563584028102503 | 0.983346621742815 | 0.929-1.041 | 12.7541157830848 | 12 | 0.3871630848178 | -0.0023668048632521 | 0.732535914060713 | 97.6844566865447 | 55.7372073284797 | 19.598030551698 | 0.932475391951415 |
| HFpEFmeta | GCST90274821 | CCL2 | Simple_mode | 13 | -0.0052489168594279 | 0.0563659998997208 | 0.925806608659999 | 0.994764834634002 | 0.891-1.111 | 12.7541157830848 | 12 | 0.3871630848178 | -0.0023668048632521 | 0.732535914060713 | 97.6844566865447 | 55.7372073284797 | 19.598030551698 | 0.932475391951415 |
| HFpEFmeta | GCST90274821 | CCL2 | Weighted_median | 13 | -0.0211285039053142 | 0.0368866120608559 | 0.5667828265884 | 0.979093139193054 | 0.911-1.053 | 12.7541157830848 | 12 | 0.3871630848178 | -0.0023668048632521 | 0.732535914060713 | 97.6844566865447 | 55.7372073284797 | 19.598030551698 | 0.932475391951415 |
| HFpEFmeta | GCST90274821 | CCL2 | Weighted_mode | 13 | -0.0153261762085627 | 0.0389368160231763 | 0.693864141229625 | 0.984790671923378 | 0.912-1.063 | 12.7541157830848 | 12 | 0.3871630848178 | -0.0023668048632521 | 0.732535914060713 | 97.6844566865447 | 55.7372073284797 | 19.598030551698 | 0.932475391951415 |
| HFpEFmeta | GCST90274766 | CCL20 | Egger | 16 | 0.0786363204130363 | 0.139251337285331 | 0.572272508009806 | 1.08181081800849 | 0.823-1.421 | 16.2957478214021 | 15 | 0.362673040957436 | -0.0052475342978732 | 0.656170682768151 | 96.3091986572494 | 26.3564236381893 | 19.862978204542 | 0.982865559987366 |
| HFpEFmeta | GCST90274766 | CCL20 | IVW_FE | 16 | 0.0193659136116771 | 0.038113967970306 | 0.611379416117806 | 1.01955464929426 | 0.946-1.099 | 16.2957478214021 | 15 | 0.362673040957436 | -0.0052475342978732 | 0.656170682768151 | 96.3091986572494 | 26.3564236381893 | 19.862978204542 | 0.982865559987366 |
| HFpEFmeta | GCST90274766 | CCL20 | IVW_RE | 16 | 0.0193659136116771 | 0.0397260772505471 | 0.625913834797983 | 1.01955464929426 | 0.943-1.102 | 16.2957478214021 | 15 | 0.362673040957436 | -0.0052475342978732 | 0.656170682768151 | 96.3091986572494 | 26.3564236381893 | 19.862978204542 | 0.982865559987366 |
| HFpEFmeta | GCST90274766 | CCL20 | Simple_mode | 16 | -0.0446121345204279 | 0.104583963883927 | 0.669694272685758 | 0.956368352174113 | 0.779-1.174 | 16.2957478214021 | 15 | 0.362673040957436 | -0.0052475342978732 | 0.656170682768151 | 96.3091986572494 | 26.3564236381893 | 19.862978204542 | 0.982865559987366 |
| HFpEFmeta | GCST90274766 | CCL20 | Weighted_median | 16 | -0.0180499955498397 | 0.0539500126060036 | 0.737950319847298 | 0.982111929904919 | 0.884-1.092 | 16.2957478214021 | 15 | 0.362673040957436 | -0.0052475342978732 | 0.656170682768151 | 96.3091986572494 | 26.3564236381893 | 19.862978204542 | 0.982865559987366 |
| HFpEFmeta | GCST90274766 | CCL20 | Weighted_mode | 16 | -0.0525980553529761 | 0.108467232365546 | 0.627732277021132 | 0.948761285371825 | 0.767-1.174 | 16.2957478214021 | 15 | 0.362673040957436 | -0.0052475342978732 | 0.656170682768151 | 96.3091986572494 | 26.3564236381893 | 19.862978204542 | 0.982865559987366 |
| HFpEFmeta | GCST90274767 | CCL23 | Egger | 13 | 0.0269933657842815 | 0.0271563913796724 | 0.320224431572338 | 1.02736098700647 | 0.974-1.084 | 12.915935645897 | 12 | 0.375180367888329 | -0.0092496499708825 | 0.0586286137059093 | 99.1113413777536 | 105.800134119843 | 19.7771828937802 | 0.982865559987366 |
| HFpEFmeta | GCST90274767 | CCL23 | IVW_FE | 13 | -0.0077283231295359 | 0.0200077912621188 | 0.699299914055532 | 0.992301463576505 | 0.954-1.032 | 12.915935645897 | 12 | 0.375180367888329 | -0.0092496499708825 | 0.0586286137059093 | 99.1113413777536 | 105.800134119843 | 19.7771828937802 | 0.982865559987366 |
| HFpEFmeta | GCST90274767 | CCL23 | IVW_RE | 13 | -0.0077283231295359 | 0.0207573286255116 | 0.709656240024656 | 0.992301463576505 | 0.953-1.034 | 12.915935645897 | 12 | 0.375180367888329 | -0.0092496499708825 | 0.0586286137059093 | 99.1113413777536 | 105.800134119843 | 19.7771828937802 | 0.982865559987366 |
| HFpEFmeta | GCST90274767 | CCL23 | Simple_mode | 13 | -0.0515359098813525 | 0.0690966296222499 | 0.45575638233974 | 0.949769543238209 | 0.829-1.088 | 12.915935645897 | 12 | 0.375180367888329 | -0.0092496499708825 | 0.0586286137059093 | 99.1113413777536 | 105.800134119843 | 19.7771828937802 | 0.982865559987366 |
| HFpEFmeta | GCST90274767 | CCL23 | Weighted_median | 13 | 0.0043979656996665 | 0.0226838014230594 | 0.846268799004158 | 1.00440765094407 | 0.961-1.050 | 12.915935645897 | 12 | 0.375180367888329 | -0.0092496499708825 | 0.0586286137059093 | 99.1113413777536 | 105.800134119843 | 19.7771828937802 | 0.982865559987366 |
| HFpEFmeta | GCST90274767 | CCL23 | Weighted_mode | 13 | 0.0096787923995121 | 0.0229663029066781 | 0.67343783052448 | 1.00972578339367 | 0.965-1.056 | 12.915935645897 | 12 | 0.375180367888329 | -0.0092496499708825 | 0.0586286137059093 | 99.1113413777536 | 105.800134119843 | 19.7771828937802 | 0.982865559987366 |
| HFpEFmeta | GCST90274768 | CCL25 | Egger | 17 | -0.0188612258107751 | 0.0214411233101338 | 0.379035253191546 | 0.981315534061634 | 0.941-1.023 | 21.5644662039796 | 16 | 0.157819206882728 | 0.0013542065465038 | 0.750483124725048 | 99.519184919853 | 200.413678774267 | 19.6788964893437 | 0.919255199544055 |
| HFpEFmeta | GCST90274768 | CCL25 | IVW_FE | 17 | -0.0146490150538948 | 0.0141091321786957 | 0.29914679973266 | 0.985457759749374 | 0.959-1.013 | 21.5644662039796 | 16 | 0.157819206882728 | 0.0013542065465038 | 0.750483124725048 | 99.519184919853 | 200.413678774267 | 19.6788964893437 | 0.919255199544055 |
| HFpEFmeta | GCST90274768 | CCL25 | IVW_RE | 17 | -0.0146490150538948 | 0.016379840441412 | 0.37114429677073 | 0.985457759749374 | 0.954-1.018 | 21.5644662039796 | 16 | 0.157819206882728 | 0.0013542065465038 | 0.750483124725048 | 99.519184919853 | 200.413678774267 | 19.6788964893437 | 0.919255199544055 |
| HFpEFmeta | GCST90274768 | CCL25 | Simple_mode | 17 | 0.101522059861006 | 0.0580135392442621 | 0.080123173447572 | 1.10685433517541 | 0.988-1.240 | 21.5644662039796 | 16 | 0.157819206882728 | 0.0013542065465038 | 0.750483124725048 | 99.519184919853 | 200.413678774267 | 19.6788964893437 | 0.919255199544055 |
| HFpEFmeta | GCST90274768 | CCL25 | Weighted_median | 17 | -0.0089137356426533 | 0.0162407396572761 | 0.583108153663995 | 0.991125873921802 | 0.960-1.023 | 21.5644662039796 | 16 | 0.157819206882728 | 0.0013542065465038 | 0.750483124725048 | 99.519184919853 | 200.413678774267 | 19.6788964893437 | 0.919255199544055 |
| HFpEFmeta | GCST90274768 | CCL25 | Weighted_mode | 17 | -0.0082934915984436 | 0.0171950960803768 | 0.629580589097015 | 0.991740804525973 | 0.959-1.026 | 21.5644662039796 | 16 | 0.157819206882728 | 0.0013542065465038 | 0.750483124725048 | 99.519184919853 | 200.413678774267 | 19.6788964893437 | 0.919255199544055 |
| HFpEFmeta | GCST90274769 | CCL28 | Egger | 8 | -0.0026377096479624 | 0.231693049445679 | 0.990916678992276 | 0.997365766051497 | 0.633-1.571 | 4.85478072643959 | 7 | 0.677679691582195 | 0.001312974733174 | 0.93002908886794 | 95.5656026340776 | 21.3064821038198 | 20.0138504155125 | 0.982865559987366 |
| HFpEFmeta | GCST90274769 | CCL28 | IVW_FE | 8 | 0.0169650603775431 | 0.0619938667405427 | 0.784348166335865 | 1.01710978427254 | 0.901-1.149 | 4.85478072643959 | 7 | 0.677679691582195 | 0.001312974733174 | 0.93002908886794 | 95.5656026340776 | 21.3064821038198 | 20.0138504155125 | 0.982865559987366 |
| HFpEFmeta | GCST90274769 | CCL28 | IVW_RE | 8 | 0.0169650603775431 | 0.0619938667405427 | 0.784348166335865 | 1.01710978427254 | 0.901-1.149 | 4.85478072643959 | 7 | 0.677679691582195 | 0.001312974733174 | 0.93002908886794 | 95.5656026340776 | 21.3064821038198 | 20.0138504155125 | 0.982865559987366 |
| HFpEFmeta | GCST90274769 | CCL28 | Simple_mode | 8 | 0.0744536959852138 | 0.141390845921732 | 0.598484771125226 | 1.07729545926247 | 0.817-1.421 | 4.85478072643959 | 7 | 0.677679691582195 | 0.001312974733174 | 0.93002908886794 | 95.5656026340776 | 21.3064821038198 | 20.0138504155125 | 0.982865559987366 |
| HFpEFmeta | GCST90274769 | CCL28 | Weighted_median | 8 | 0.0490169358582694 | 0.0837378333437491 | 0.558304412443345 | 1.05023813727365 | 0.891-1.238 | 4.85478072643959 | 7 | 0.677679691582195 | 0.001312974733174 | 0.93002908886794 | 95.5656026340776 | 21.3064821038198 | 20.0138504155125 | 0.982865559987366 |
| HFpEFmeta | GCST90274769 | CCL28 | Weighted_mode | 8 | 0.0713178306599213 | 0.1456131223247 | 0.624292327699206 | 1.07392249712822 | 0.807-1.429 | 4.85478072643959 | 7 | 0.677679691582195 | 0.001312974733174 | 0.93002908886794 | 95.5656026340776 | 21.3064821038198 | 20.0138504155125 | 0.982865559987366 |
| HFpEFmeta | GCST90274825 | CCL3 | Egger | 9 | 0.0393774702526337 | 0.0340661758311703 | 0.247717528198305 | 1.04016304016184 | 0.973-1.112 | 2.68381224815789 | 8 | 0.952608169298703 | -0.0040281143532729 | 0.500306313802676 | 99.2385929067629 | 135.156502655912 | 20.1515797325377 | 0.883642985875133 |
| HFpEFmeta | GCST90274825 | CCL3 | IVW_FE | 9 | 0.0222511050998781 | 0.0226902932248177 | 0.32676821549504 | 1.0225005073289 | 0.978-1.069 | 2.68381224815789 | 8 | 0.952608169298703 | -0.0040281143532729 | 0.500306313802676 | 99.2385929067629 | 135.156502655912 | 20.1515797325377 | 0.883642985875133 |
| HFpEFmeta | GCST90274825 | CCL3 | IVW_RE | 9 | 0.0222511050998781 | 0.0226902932248177 | 0.32676821549504 | 1.0225005073289 | 0.978-1.069 | 2.68381224815789 | 8 | 0.952608169298703 | -0.0040281143532729 | 0.500306313802676 | 99.2385929067629 | 135.156502655912 | 20.1515797325377 | 0.883642985875133 |
| HFpEFmeta | GCST90274825 | CCL3 | Simple_mode | 9 | 0.0222227844753825 | 0.0551870112928332 | 0.687182598708068 | 1.02247154988603 | 0.918-1.139 | 2.68381224815789 | 8 | 0.952608169298703 | -0.0040281143532729 | 0.500306313802676 | 99.2385929067629 | 135.156502655912 | 20.1515797325377 | 0.883642985875133 |
| HFpEFmeta | GCST90274825 | CCL3 | Weighted_median | 9 | 0.0301498799809527 | 0.0247948418282299 | 0.223994872890308 | 1.03060899003409 | 0.982-1.082 | 2.68381224815789 | 8 | 0.952608169298703 | -0.0040281143532729 | 0.500306313802676 | 99.2385929067629 | 135.156502655912 | 20.1515797325377 | 0.883642985875133 |
| HFpEFmeta | GCST90274825 | CCL3 | Weighted_mode | 9 | 0.0307273505011592 | 0.0248672443622305 | 0.216586596896195 | 1.0312043082165 | 0.982-1.083 | 2.68381224815789 | 8 | 0.952608169298703 | -0.0040281143532729 | 0.500306313802676 | 99.2385929067629 | 135.156502655912 | 20.1515797325377 | 0.883642985875133 |
| HFpEFmeta | GCST90274770 | CCL4 | Egger | 11 | 0.0602973088532358 | 0.039448964994101 | 0.126391173861857 | 1.06215228688521 | 0.983-1.148 | 9.08314643029118 | 10 | 0.5242313056962 | -0.0078277593836026 | 0.129064899284806 | 98.6668960042269 | 71.0664022624415 | 19.7284027777778 | 0.921008909087948 |

| outcome | gcst | gene | method | n_iv | beta | se | p | OR | OR_95CI | Q | Q_df | Q_p | egger_intercept | egger_intercept_p | I2_GX | mean_F | min_F | FDR |
|---|---|---|---|---|---|---|---|---|---|---|---|---|---|---|---|---|---|---|
| HFpEFmeta | GCST90274770 | CCL4 | IVW_FE | 11 | 0.0168760037176092 | 0.0271624693105279 | 0.534403185276517 | 1.01701920790564 | 0.964-1.073 | 9.08314643029118 | 10 | 0.5242313056962 | -0.0078277593836026 | 0.129064899284806 | 98.6668960042269 | 71.0664022624415 | 19.7284027777778 | 0.921008909087948 |
| HFpEFmeta | GCST90274770 | CCL4 | IVW_RE | 11 | 0.0168760037176092 | 0.0271624693105279 | 0.534403185276517 | 1.01701920790564 | 0.964-1.073 | 9.08314643029118 | 10 | 0.5242313056962 | -0.0078277593836026 | 0.129064899284806 | 98.6668960042269 | 71.0664022624415 | 19.7284027777778 | 0.921008909087948 |
| HFpEFmeta | GCST90274770 | CCL4 | Simple_mode | 11 | -0.0942134573158082 | 0.0954701624415895 | 0.323722714043495 | 0.910088476462311 | 0.755-1.097 | 9.08314643029118 | 10 | 0.5242313056962 | -0.0078277593836026 | 0.129064899284806 | 98.6668960042269 | 71.0664022624415 | 19.7284027777778 | 0.921008909087948 |
| HFpEFmeta | GCST90274770 | CCL4 | Weighted_median | 11 | 0.0283408094127848 | 0.0303207458251823 | 0.349942785963105 | 1.02874623108215 | 0.969-1.092 | 9.08314643029118 | 10 | 0.5242313056962 | -0.0078277593836026 | 0.129064899284806 | 98.6668960042269 | 71.0664022624415 | 19.7284027777778 | 0.921008909087948 |
| HFpEFmeta | GCST90274770 | CCL4 | Weighted_mode | 11 | 0.0405874353160329 | 0.0305250250242973 | 0.183635389189484 | 1.04142236281525 | 0.981-1.106 | 9.08314643029118 | 10 | 0.5242313056962 | -0.0078277593836026 | 0.129064899284806 | 98.6668960042269 | 71.0664022624415 | 19.7284027777778 | 0.921008909087948 |
| HFpEFmeta | GCST90274823 | CCL7 | Egger | 10 | -0.0239063262522618 | 0.131248257330544 | 0.855468262288144 | 0.976377166382681 | 0.755-1.263 | 6.33437399042657 | 9 | 0.706042178695346 | 0.0030515218808731 | 0.800604945510899 | 95.4483310385079 | 26.3016367073693 | 19.8539960201768 | 0.982865559987366 |
| HFpEFmeta | GCST90274823 | CCL7 | IVW_FE | 10 | 0.0073945930715791 | 0.0432069692659042 | 0.864110911853061 | 1.00742200058909 | 0.926-1.096 | 6.33437399042657 | 9 | 0.706042178695346 | 0.0030515218808731 | 0.800604945510899 | 95.4483310385079 | 26.3016367073693 | 19.8539960201768 | 0.982865559987366 |
| HFpEFmeta | GCST90274823 | CCL7 | IVW_RE | 10 | 0.0073945930715791 | 0.0432069692659042 | 0.864110911853061 | 1.00742200058909 | 0.926-1.096 | 6.33437399042657 | 9 | 0.706042178695346 | 0.0030515218808731 | 0.800604945510899 | 95.4483310385079 | 26.3016367073693 | 19.8539960201768 | 0.982865559987366 |
| HFpEFmeta | GCST90274823 | CCL7 | Simple_mode | 10 | -0.0456765510650783 | 0.0842344971505137 | 0.587643065154189 | 0.955350919459447 | 0.810-1.127 | 6.33437399042657 | 9 | 0.706042178695346 | 0.0030515218808731 | 0.800604945510899 | 95.4483310385079 | 26.3016367073693 | 19.8539960201768 | 0.982865559987366 |
| HFpEFmeta | GCST90274823 | CCL7 | Weighted_median | 10 | -0.0210123193012832 | 0.0567764701509459 | 0.71131654218719 | 0.979206901350318 | 0.876-1.094 | 6.33437399042657 | 9 | 0.706042178695346 | 0.0030515218808731 | 0.800604945510899 | 95.4483310385079 | 26.3016367073693 | 19.8539960201768 | 0.982865559987366 |
| HFpEFmeta | GCST90274823 | CCL7 | Weighted_mode | 10 | -0.042545882983557 | 0.0760474975149759 | 0.575844682420873 | 0.958346492715786 | 0.826-1.112 | 6.33437399042657 | 9 | 0.706042178695346 | 0.0030515218808731 | 0.800604945510899 | 95.4483310385079 | 26.3016367073693 | 19.8539960201768 | 0.982865559987366 |
| HFpEFmeta | GCST90274822 | CCL8 | Egger | 18 | -0.0152494645557102 | 0.0168492422532443 | 0.365437080091268 | 0.984866219741197 | 0.953-1.018 | 23.0400401220663 | 17 | 0.147951697672166 | -0.0002562121551059 | 0.950166060301439 | 99.537919207683 | 216.113351682873 | 19.662687893843 | 0.793500586116138 |
| HFpEFmeta | GCST90274822 | CCL8 | IVW_FE | 18 | -0.015787631205766 | 0.0120703971629174 | 0.190885906434026 | 0.984336340181508 | 0.961-1.008 | 23.0400401220663 | 17 | 0.147951697672166 | -0.0002562121551059 | 0.950166060301439 | 99.537919207683 | 216.113351682873 | 19.662687893843 | 0.793500586116138 |
| HFpEFmeta | GCST90274822 | CCL8 | IVW_RE | 18 | -0.015787631205766 | 0.0140520185727965 | 0.261219511477626 | 0.984336340181508 | 0.958-1.012 | 23.0400401220663 | 17 | 0.147951697672166 | -0.0002562121551059 | 0.950166060301439 | 99.537919207683 | 216.113351682873 | 19.662687893843 | 0.793500586116138 |
| HFpEFmeta | GCST90274822 | CCL8 | Simple_mode | 18 | -0.0009690520102787 | 0.0720203883896386 | 0.989264591245609 | 0.999031417368991 | 0.868-1.150 | 23.0400401220663 | 17 | 0.147951697672166 | -0.0002562121551059 | 0.950166060301439 | 99.537919207683 | 216.113351682873 | 19.662687893843 | 0.793500586116138 |
| HFpEFmeta | GCST90274822 | CCL8 | Weighted_median | 18 | -0.0142888636994816 | 0.0126255533382833 | 0.257743094460893 | 0.985812737615308 | 0.962-1.011 | 23.0400401220663 | 17 | 0.147951697672166 | -0.0002562121551059 | 0.950166060301439 | 99.537919207683 | 216.113351682873 | 19.662687893843 | 0.793500586116138 |
| HFpEFmeta | GCST90274822 | CCL8 | Weighted_mode | 18 | -0.0127016653787971 | 0.0129409350604644 | 0.326340992892894 | 0.987378660323167 | 0.963-1.013 | 23.0400401220663 | 17 | 0.147951697672166 | -0.0002562121551059 | 0.950166060301439 | 99.537919207683 | 216.113351682873 | 19.662687893843 | 0.793500586116138 |
| HFpEFmeta | GCST90274771 | CD244 | Egger | 12 | -0.054235789517569 | 0.0630587046192122 | 0.389742682498814 | 0.947208738277455 | 0.837-1.072 | 8.25933272532634 | 11 | 0.689902052366211 | 0.0016931413378688 | 0.788984616859714 | 98.0550888907843 | 48.6540500857266 | 19.5443555267199 | 0.793500586116138 |
| HFpEFmeta | GCST90274771 | CD244 | IVW_FE | 12 | -0.0397488593003708 | 0.0323462795521909 | 0.219126501227471 | 0.961030762786093 | 0.902-1.024 | 8.25933272532634 | 11 | 0.689902052366211 | 0.0016931413378688 | 0.788984616859714 | 98.0550888907843 | 48.6540500857266 | 19.5443555267199 | 0.793500586116138 |
| HFpEFmeta | GCST90274771 | CD244 | IVW_RE | 12 | -0.0397488593003708 | 0.0323462795521909 | 0.219126501227471 | 0.961030762786093 | 0.902-1.024 | 8.25933272532634 | 11 | 0.689902052366211 | 0.0016931413378688 | 0.788984616859714 | 98.0550888907843 | 48.6540500857266 | 19.5443555267199 | 0.793500586116138 |
| HFpEFmeta | GCST90274771 | CD244 | Simple_mode | 12 | -0.0343108344738766 | 0.0752698372756898 | 0.648506644446159 | 0.966271107581698 | 0.834-1.120 | 8.25933272532634 | 11 | 0.689902052366211 | 0.0016931413378688 | 0.788984616859714 | 98.0550888907843 | 48.6540500857266 | 19.5443555267199 | 0.793500586116138 |
| HFpEFmeta | GCST90274771 | CD244 | Weighted_median | 12 | -0.0568079678739129 | 0.0402910591270498 | 0.158557459142643 | 0.944775479191653 | 0.873-1.022 | 8.25933272532634 | 11 | 0.689902052366211 | 0.0016931413378688 | 0.788984616859714 | 98.0550888907843 | 48.6540500857266 | 19.5443555267199 | 0.793500586116138 |
| HFpEFmeta | GCST90274771 | CD244 | Weighted_mode | 12 | -0.0588181888467815 | 0.0433045327922981 | 0.174385782294011 | 0.942878179343617 | 0.866-1.026 | 8.25933272532634 | 11 | 0.689902052366211 | 0.0016931413378688 | 0.788984616859714 | 98.0550888907843 | 48.6540500857266 | 19.5443555267199 | 0.793500586116138 |
| HFpEFmeta | GCST90274832 | CD274 | Egger | 17 | 0.0659962956987321 | 0.0686786489744348 | 0.336580618280766 | 1.06822276013974 | 0.934-1.222 | 14.4023804533133 | 16 | 0.56876439129111 | -0.0091932332344887 | 0.133171468516131 | 96.6639255841576 | 28.2121148288008 | 19.7790858725762 | 0.919255199544055 |
| HFpEFmeta | GCST90274832 | CD274 | IVW_FE | 17 | -0.0257358100564175 | 0.0313907307098434 | 0.412299453181023 | 0.974592533146603 | 0.916-1.036 | 14.4023804533133 | 16 | 0.56876439129111 | -0.0091932332344887 | 0.133171468516131 | 96.6639255841576 | 28.2121148288008 | 19.7790858725762 | 0.919255199544055 |
| HFpEFmeta | GCST90274832 | CD274 | IVW_RE | 17 | -0.0257358100564175 | 0.0313907307098434 | 0.412299453181023 | 0.974592533146603 | 0.916-1.036 | 14.4023804533133 | 16 | 0.56876439129111 | -0.0091932332344887 | 0.133171468516131 | 96.6639255841576 | 28.2121148288008 | 19.7790858725762 | 0.919255199544055 |
| HFpEFmeta | GCST90274832 | CD274 | Simple_mode | 17 | 0.0416163784093456 | 0.0841600669931957 | 0.620959605854604 | 1.04249447864119 | 0.884-1.229 | 14.4023804533133 | 16 | 0.56876439129111 | -0.0091932332344887 | 0.133171468516131 | 96.6639255841576 | 28.2121148288008 | 19.7790858725762 | 0.919255199544055 |
| HFpEFmeta | GCST90274832 | CD274 | Weighted_median | 17 | -0.0135312609178984 | 0.0462712416348575 | 0.769955201462965 | 0.986559875068416 | 0.901-1.080 | 14.4023804533133 | 16 | 0.56876439129111 | -0.0091932332344887 | 0.133171468516131 | 96.6639255841576 | 28.2121148288008 | 19.7790858725762 | 0.919255199544055 |
| HFpEFmeta | GCST90274832 | CD274 | Weighted_mode | 17 | 0.0164437934676196 | 0.0781574652709764 | 0.833360856961487 | 1.01657973675836 | 0.872-1.185 | 14.4023804533133 | 16 | 0.56876439129111 | -0.0091932332344887 | 0.133171468516131 | 96.6639255841576 | 28.2121148288008 | 19.7790858725762 | 0.919255199544055 |
| HFpEFmeta | GCST90274772 | CD40LG | Egger | 8 | -0.0269294564307786 | 0.0281466404534297 | 0.338690617424002 | 0.973429908322428 | 0.921-1.029 | 5.10477092726615 | 7 | 0.647179141017691 | -0.0009790641361579 | 0.851461558791119 | 99.436098707827 | 181.00721093661 | 19.6230149388864 | 0.793500586116138 |
| HFpEFmeta | GCST90274772 | CD40LG | IVW_FE | 8 | -0.0304069484026011 | 0.0211506832663544 | 0.150537834446668 | 0.970050692634208 | 0.931-1.011 | 5.10477092726615 | 7 | 0.647179141017691 | -0.0009790641361579 | 0.851461558791119 | 99.436098707827 | 181.00721093661 | 19.6230149388864 | 0.793500586116138 |
| HFpEFmeta | GCST90274772 | CD40LG | IVW_RE | 8 | -0.0304069484026011 | 0.0211506832663544 | 0.150537834446668 | 0.970050692634208 | 0.931-1.011 | 5.10477092726615 | 7 | 0.647179141017691 | -0.0009790641361579 | 0.851461558791119 | 99.436098707827 | 181.00721093661 | 19.6230149388864 | 0.793500586116138 |
| HFpEFmeta | GCST90274772 | CD40LG | Simple_mode | 8 | -0.0485759142626265 | 0.0719479886373366 | 0.499578441160767 | 0.952585021771387 | 0.827-1.097 | 5.10477092726615 | 7 | 0.647179141017691 | -0.0009790641361579 | 0.851461558791119 | 99.436098707827 | 181.00721093661 | 19.6230149388864 | 0.793500586116138 |
| HFpEFmeta | GCST90274772 | CD40LG | Weighted_median | 8 | -0.0284494100236906 | 0.0220001314906389 | 0.195960128136562 | 0.97195146390391 | 0.931-1.015 | 5.10477092726615 | 7 | 0.647179141017691 | -0.0009790641361579 | 0.851461558791119 | 99.436098707827 | 181.00721093661 | 19.6230149388864 | 0.793500586116138 |
| HFpEFmeta | GCST90274772 | CD40LG | Weighted_mode | 8 | -0.0295654259991263 | 0.0234387700066174 | 0.207168432402308 | 0.970867355596461 | 0.927-1.017 | 5.10477092726615 | 7 | 0.647179141017691 | -0.0009790641361579 | 0.851461558791119 | 99.436098707827 | 181.00721093661 | 19.6230149388864 | 0.793500586116138 |
| HFpEFmeta | GCST90274773 | CD5 | Egger | 8 | 0.0508532973564322 | 0.135908092557717 | 0.7082747419199 | 1.05216852605619 | 0.806-1.373 | 4.40084710045272 | 7 | 0.73262170407746 | -0.0020259478096381 | 0.869000004853506 | 97.1414721936665 | 31.544735215018 | 19.8276966892132 | 0.921008909087948 |
| HFpEFmeta | GCST90274773 | CD5 | IVW_FE | 8 | 0.029898417872301 | 0.0482521622005114 | 0.53550235803022 | 1.03034986350587 | 0.937-1.133 | 4.40084710045272 | 7 | 0.73262170407746 | -0.0020259478096381 | 0.869000004853506 | 97.1414721936665 | 31.544735215018 | 19.8276966892132 | 0.921008909087948 |
| HFpEFmeta | GCST90274773 | CD5 | IVW_RE | 8 | 0.029898417872301 | 0.0482521622005114 | 0.53550235803022 | 1.03034986350587 | 0.937-1.133 | 4.40084710045272 | 7 | 0.73262170407746 | -0.0020259478096381 | 0.869000004853506 | 97.1414721936665 | 31.544735215018 | 19.8276966892132 | 0.921008909087948 |
| HFpEFmeta | GCST90274773 | CD5 | Simple_mode | 8 | 0.0963823491707539 | 0.0930355282514759 | 0.300214468825992 | 1.10118001878003 | 0.918-1.321 | 4.40084710045272 | 7 | 0.73262170407746 | -0.0020259478096381 | 0.869000004853506 | 97.1414721936665 | 31.544735215018 | 19.8276966892132 | 0.921008909087948 |
| HFpEFmeta | GCST90274773 | CD5 | Weighted_median | 8 | 0.0617610012900944 | 0.0625836628051094 | 0.323713721633692 | 1.0637080894848 | 0.941-1.203 | 4.40084710045272 | 7 | 0.73262170407746 | -0.0020259478096381 | 0.869000004853506 | 97.1414721936665 | 31.544735215018 | 19.8276966892132 | 0.921008909087948 |
| HFpEFmeta | GCST90274773 | CD5 | Weighted_mode | 8 | 0.075846093084875 | 0.0700176879816771 | 0.278701068034427 | 1.07879652713418 | 0.940-1.237 | 4.40084710045272 | 7 | 0.73262170407746 | -0.0020259478096381 | 0.869000004853506 | 97.1414721936665 | 31.544735215018 | 19.8276966892132 | 0.921008909087948 |
| HFpEFmeta | GCST90274774 | CD6 | Egger | 8 | 0.0296133314705833 | 0.023624013127275 | 0.210014084500328 | 1.03005616663726 | 0.983-1.079 | 8.68506938360467 | 7 | 0.276064403086268 | -0.0087442217434884 | 0.11570283648067 | 99.6512479386142 | 305.983646820265 | 20.4427642632771 | 0.982865559987366 |
| HFpEFmeta | GCST90274774 | CD6 | IVW_FE | 8 | 0.0057286872608535 | 0.0178778192046644 | 0.748638246591745 | 1.00574512756852 | 0.971-1.042 | 8.68506938360467 | 7 | 0.276064403086268 | -0.0087442217434884 | 0.11570283648067 | 99.6512479386142 | 305.983646820265 | 20.4427642632771 | 0.982865559987366 |
| HFpEFmeta | GCST90274774 | CD6 | IVW_RE | 8 | 0.0057286872608535 | 0.019913709490213 | 0.773595110143934 | 1.00574512756852 | 0.967-1.046 | 8.68506938360467 | 7 | 0.276064403086268 | -0.0087442217434884 | 0.11570283648067 | 99.6512479386142 | 305.983646820265 | 20.4427642632771 | 0.982865559987366 |
| HFpEFmeta | GCST90274774 | CD6 | Simple_mode | 8 | -0.0455689127363616 | 0.0532891379114296 | 0.392481549032335 | 0.955453757370307 | 0.861-1.061 | 8.68506938360467 | 7 | 0.276064403086268 | -0.0087442217434884 | 0.11570283648067 | 99.6512479386142 | 305.983646820265 | 20.4427642632771 | 0.982865559987366 |
| HFpEFmeta | GCST90274774 | CD6 | Weighted_median | 8 | 0.0107613542142342 | 0.0189686845657243 | 0.570495355780339 | 1.01081946585273 | 0.974-1.049 | 8.68506938360467 | 7 | 0.276064403086268 | -0.0087442217434884 | 0.11570283648067 | 99.6512479386142 | 305.983646820265 | 20.4427642632771 | 0.982865559987366 |
| HFpEFmeta | GCST90274774 | CD6 | Weighted_mode | 8 | 0.0128394463250462 | 0.0199190220797363 | 0.519197997401219 | 1.012922225918 | 0.974-1.053 | 8.68506938360467 | 7 | 0.276064403086268 | -0.0087442217434884 | 0.11570283648067 | 99.6512479386142 | 305.983646820265 | 20.4427642632771 | 0.982865559987366 |
| HFpEFmeta | GCST90274775 | CDCP1 | Egger | 17 | 0.0025202222360149 | 0.0729667680899667 | 0.972447091672962 | 1.00252340066563 | 0.869-1.157 | 30.8344792052771 | 16 | 0.014126175742298 | -0.0012125502359907 | 0.870173260928714 | 98.4709973922313 | 61.7619933778931 | 20.1307071814551 | 0.982865559987366 |
| HFpEFmeta | GCST90274775 | CDCP1 | IVW_FE | 17 | -0.0076317780611493 | 0.0267275818497295 | 0.775230912582753 | 0.992397270013911 | 0.942-1.046 | 30.8344792052771 | 16 | 0.014126175742298 | -0.0012125502359907 | 0.870173260928714 | 98.4709973922313 | 61.7619933778931 | 20.1307071814551 | 0.982865559987366 |
| HFpEFmeta | GCST90274775 | CDCP1 | IVW_RE | 17 | -0.0076317780611493 | 0.0371037654267908 | 0.837035079979093 | 0.992397270013911 | 0.923-1.067 | 30.8344792052771 | 16 | 0.014126175742298 | -0.0012125502359907 | 0.870173260928714 | 98.4709973922313 | 61.7619933778931 | 20.1307071814551 | 0.982865559987366 |
| HFpEFmeta | GCST90274775 | CDCP1 | Simple_mode | 17 | 0.0396375496513521 | 0.0764599974710153 | 0.604172947380324 | 1.04043360032194 | 0.896-1.209 | 30.8344792052771 | 16 | 0.014126175742298 | -0.0012125502359907 | 0.870173260928714 | 98.4709973922313 | 61.7619933778931 | 20.1307071814551 | 0.982865559987366 |
| HFpEFmeta | GCST90274775 | CDCP1 | Weighted_median | 17 | 0.0129028512908628 | 0.0387272155991539 | 0.739003918292413 | 1.01298645225323 | 0.939-1.093 | 30.8344792052771 | 16 | 0.014126175742298 | -0.0012125502359907 | 0.870173260928714 | 98.4709973922313 | 61.7619933778931 | 20.1307071814551 | 0.982865559987366 |
| HFpEFmeta | GCST90274775 | CDCP1 | Weighted_mode | 17 | 0.0254961281269892 | 0.037382494759776 | 0.495217524895662 | 1.02582393440275 | 0.953-1.104 | 30.8344792052771 | 16 | 0.014126175742298 | -0.0012125502359907 | 0.870173260928714 | 98.4709973922313 | 61.7619933778931 | 20.1307071814551 | 0.982865559987366 |
| HFpEFmeta | GCST90274776 | CSF1 | Egger | 14 | -0.0425042628834252 | 0.113659486962178 | 0.708433021159857 | 0.958386380022825 | 0.767-1.198 | 17.6882986206957 | 13 | 0.169717162675602 | 0.0035921815135562 | 0.714977552914775 | 97.2092799304081 | 34.4548857054057 | 19.5915076592314 | 0.982865559987366 |
| HFpEFmeta | GCST90274776 | CSF1 | IVW_FE | 14 | -0.0043077685061975 | 0.0368353861133169 | 0.906902470260993 | 0.995701496619774 | 0.926-1.070 | 17.6882986206957 | 13 | 0.169717162675602 | 0.0035921815135562 | 0.714977552914775 | 97.2092799304081 | 34.4548857054057 | 19.5915076592314 | 0.982865559987366 |
| HFpEFmeta | GCST90274776 | CSF1 | IVW_RE | 14 | -0.0043077685061975 | 0.0429671532821473 | 0.920140098247247 | 0.995701496619774 | 0.915-1.083 | 17.6882986206957 | 13 | 0.169717162675602 | 0.0035921815135562 | 0.714977552914775 | 97.2092799304081 | 34.4548857054057 | 19.5915076592314 | 0.982865559987366 |
| HFpEFmeta | GCST90274776 | CSF1 | Simple_mode | 14 | 0.118597578341138 | 0.0967036501504049 | 0.220047323353118 | 1.12591673382908 | 0.932-1.361 | 17.6882986206957 | 13 | 0.169717162675602 | 0.0035921815135562 | 0.714977552914775 | 97.2092799304081 | 34.4548857054057 | 19.5915076592314 | 0.982865559987366 |
| HFpEFmeta | GCST90274776 | CSF1 | Weighted_median | 14 | -0.0199818482670362 | 0.0506936543093345 | 0.693456544405866 | 0.980216465772806 | 0.888-1.083 | 17.6882986206957 | 13 | 0.169717162675602 | 0.0035921815135562 | 0.714977552914775 | 97.2092799304081 | 34.4548857054057 | 19.5915076592314 | 0.982865559987366 |
| HFpEFmeta | GCST90274776 | CSF1 | Weighted_mode | 14 | -0.0071815236422668 | 0.0547402525103222 | 0.895622840014181 | 0.992844201878995 | 0.892-1.105 | 17.6882986206957 | 13 | 0.169717162675602 | 0.0035921815135562 | 0.714977552914775 | 97.2092799304081 | 34.4548857054057 | 19.5915076592314 | 0.982865559987366 |
| HFpEFmeta | GCST90274777 | CST5 | Egger | 23 | -0.0125830951992133 | 0.0759291858916732 | 0.868376160498866 | 0.987495740929236 | 0.851-1.146 | 19.4283074142747 | 22 | 0.618752642378251 | 0.0047757598191886 | 0.419494031793851 | 95.8444668608552 | 32.9520974486141 | 19.5588176949018 | 0.793500586116138 |
| HFpEFmeta | GCST90274777 | CST5 | IVW_FE | 23 | 0.0441231248103306 | 0.0288326275392235 | 0.125937726894507 | 1.04511102606383 | 0.988-1.106 | 19.4283074142747 | 22 | 0.618752642378251 | 0.0047757598191886 | 0.419494031793851 | 95.8444668608552 | 32.9520974486141 | 19.5588176949018 | 0.793500586116138 |
| HFpEFmeta | GCST90274777 | CST5 | IVW_RE | 23 | 0.0441231248103306 | 0.0288326275392235 | 0.125937726894507 | 1.04511102606383 | 0.988-1.106 | 19.4283074142747 | 22 | 0.618752642378251 | 0.0047757598191886 | 0.419494031793851 | 95.8444668608552 | 32.9520974486141 | 19.5588176949018 | 0.793500586116138 |
| HFpEFmeta | GCST90274777 | CST5 | Simple_mode | 23 | 0.0721412846291091 | 0.0742576142056177 | 0.33129926982123 | 1.07480718707181 | 0.929-1.243 | 19.4283074142747 | 22 | 0.618752642378251 | 0.0047757598191886 | 0.419494031793851 | 95.8444668608552 | 32.9520974486141 | 19.5588176949018 | 0.793500586116138 |
| HFpEFmeta | GCST90274777 | CST5 | Weighted_median | 23 | 0.0442120348185575 | 0.0413229473809165 | 0.284657640671035 | 1.04520395102468 | 0.964-1.133 | 19.4283074142747 | 22 | 0.618752642378251 | 0.0047757598191886 | 0.419494031793851 | 95.8444668608552 | 32.9520974486141 | 19.5588176949018 | 0.793500586116138 |
| HFpEFmeta | GCST90274777 | CST5 | Weighted_mode | 23 | 0.0278917437955842 | 0.0554429547222674 | 0.614914340723323 | 1.02828436023387 | 0.922-1.146 | 19.4283074142747 | 22 | 0.618752642378251 | 0.0047757598191886 | 0.419494031793851 | 95.8444668608552 | 32.9520974486141 | 19.5588176949018 | 0.793500586116138 |
| HFpEFmeta | GCST90274778 | CX3CL1 | Egger | 16 | -0.190377450970818 | 0.14682765338643 | 0.194767174696821 | 0.826647056316135 | 0.620-1.102 | 20.9613527816258 | 15 | 0.138068663526383 | 0.0134993535594025 | 0.270536311828526 | 96.4119049882937 | 26.4925434548713 | 19.6870388740778 | 0.919255199544055 |
| HFpEFmeta | GCST90274778 | CX3CL1 | IVW_FE | 16 | -0.0356237733533332 | 0.0364616836982161 | 0.328559534200925 | 0.965003285145266 | 0.898-1.036 | 20.9613527816258 | 15 | 0.138068663526383 | 0.0134993535594025 | 0.270536311828526 | 96.4119049882937 | 26.4925434548713 | 19.6870388740778 | 0.919255199544055 |
| HFpEFmeta | GCST90274778 | CX3CL1 | IVW_RE | 16 | -0.0356237733533332 | 0.0431023295786626 | 0.408524491590295 | 0.965003285145266 | 0.887-1.050 | 20.9613527816258 | 15 | 0.138068663526383 | 0.0134993535594025 | 0.270536311828526 | 96.4119049882937 | 26.4925434548713 | 19.6870388740778 | 0.919255199544055 |
| HFpEFmeta | GCST90274778 | CX3CL1 | Simple_mode | 16 | -0.0694589885909597 | 0.0929430432276732 | 0.45486527031596 | 0.93289839207758 | 0.778-1.119 | 20.9613527816258 | 15 | 0.138068663526383 | 0.0134993535594025 | 0.270536311828526 | 96.4119049882937 | 26.4925434548713 | 19.6870388740778 | 0.919255199544055 |
| HFpEFmeta | GCST90274778 | CX3CL1 | Weighted_median | 16 | -0.0469393777843405 | 0.0544574170256793 | 0.388716981357484 | 0.954145238235542 | 0.858-1.062 | 20.9613527816258 | 15 | 0.138068663526383 | 0.0134993535594025 | 0.270536311828526 | 96.4119049882937 | 26.4925434548713 | 19.6870388740778 | 0.919255199544055 |
| HFpEFmeta | GCST90274778 | CX3CL1 | Weighted_mode | 16 | -0.0472753621402043 | 0.096307350444032 | 0.62351125027211 | 0.953824714210817 | 0.790-1.152 | 20.9613527816258 | 15 | 0.138068663526383 | 0.0134993535594025 | 0.270536311828526 | 96.4119049882937 | 26.4925434548713 | 19.6870388740778 | 0.919255199544055 |
| HFpEFmeta | GCST90274779 | CXCL1 | Egger | 10 | -0.0307913342461348 | 0.0462806944593083 | 0.505847739492925 | 0.969677890534964 | 0.886-1.062 | 8.69109669725961 | 9 | 0.466263313545911 | -0.0003922079860222 | 0.950869048756133 | 98.7267467331011 | 74.2515634905435 | 19.8594595051379 | 0.793500586116138 |
| HFpEFmeta | GCST90274779 | CXCL1 | IVW_FE | 10 | -0.0329907960366996 | 0.0282673286373761 | 0.243170033811642 | 0.967547464819408 | 0.915-1.023 | 8.69109669725961 | 9 | 0.466263313545911 | -0.0003922079860222 | 0.950869048756133 | 98.7267467331011 | 74.2515634905435 | 19.8594595051379 | 0.793500586116138 |
| HFpEFmeta | GCST90274779 | CXCL1 | IVW_RE | 10 | -0.0329907960366996 | 0.0282673286373761 | 0.243170033811642 | 0.967547464819408 | 0.915-1.023 | 8.69109669725961 | 9 | 0.466263313545911 | -0.0003922079860222 | 0.950869048756133 | 98.7267467331011 | 74.2515634905435 | 19.8594595051379 | 0.793500586116138 |
| HFpEFmeta | GCST90274779 | CXCL1 | Simple_mode | 10 | -0.0307752759826328 | 0.0661361596787033 | 0.641693673224854 | 0.969693462003067 | 0.852-1.104 | 8.69109669725961 | 9 | 0.466263313545911 | -0.0003922079860222 | 0.950869048756133 | 98.7267467331011 | 74.2515634905435 | 19.8594595051379 | 0.793500586116138 |
| HFpEFmeta | GCST90274779 | CXCL1 | Weighted_median | 10 | -0.0402091163996298 | 0.0322249661551175 | 0.212117908214687 | 0.960588543330043 | 0.902-1.023 | 8.69109669725961 | 9 | 0.466263313545911 | -0.0003922079860222 | 0.950869048756133 | 98.7267467331011 | 74.2515634905435 | 19.8594595051379 | 0.793500586116138 |
| HFpEFmeta | GCST90274779 | CXCL1 | Weighted_mode | 10 | -0.0407532072133265 | 0.0325441513780018 | 0.210481091596324 | 0.960066038085916 | 0.901-1.023 | 8.69109669725961 | 9 | 0.466263313545911 | -0.0003922079860222 | 0.950869048756133 | 98.7267467331011 | 74.2515634905435 | 19.8594595051379 | 0.793500586116138 |
| HFpEFmeta | GCST90274780 | CXCL10 | Egger | 9 | -0.0680112315325172 | 0.216495189393825 | 0.753409684435056 | 0.934249980459252 | 0.611-1.428 | 11.4494071547075 | 8 | 0.177511707521594 | 0.0062107793345598 | 0.692010430833548 | 96.4708275170238 | 25.2022885043302 | 20.3226456815817 | 0.982865559987366 |
| HFpEFmeta | GCST90274780 | CXCL10 | IVW_FE | 9 | 0.0135942566176701 | 0.0526285015746895 | 0.796170772306235 | 1.0136870786628 | 0.914-1.124 | 11.4494071547075 | 8 | 0.177511707521594 | 0.0062107793345598 | 0.692010430833548 | 96.4708275170238 | 25.2022885043302 | 20.3226456815817 | 0.982865559987366 |

| outcome | gcst | gene | method | n_iv | beta | se | p | OR | OR_95CI | Q | Q_df | Q_p | egger_intercept | egger_intercept_p | I2_GX | mean_F | min_F | FDR |
|---|---|---|---|---|---|---|---|---|---|---|---|---|---|---|---|---|---|---|
| HFpEFmeta | GCST90274780 | CXCL10 | IVW_RE | 9 | 0.0135942566176701 | 0.0629604047689663 | 0.829052013455515 | 1.0136870786628 | 0.896-1.147 | 11.4494071547075 | 8 | 0.177511707521594 | 0.0062107793345598 | 0.692010430833548 | 96.4708275170238 | 25.2022885043302 | 20.3226456815817 | 0.982865559987366 |
| HFpEFmeta | GCST90274780 | CXCL10 | Simple_mode | 9 | -0.125480607277473 | 0.132194446394569 | 0.34251259789148 | 0.882072870055588 | 0.681-1.143 | 11.4494071547075 | 8 | 0.177511707521594 | 0.0062107793345598 | 0.692010430833548 | 96.4708275170238 | 25.2022885043302 | 20.3226456815817 | 0.982865559987366 |
| HFpEFmeta | GCST90274780 | CXCL10 | Weighted_median | 9 | -0.0161125864115697 | 0.0752301222183747 | 0.830408777053773 | 0.98401652692881 | 0.849-1.140 | 11.4494071547075 | 8 | 0.177511707521594 | 0.0062107793345598 | 0.692010430833548 | 96.4708275170238 | 25.2022885043302 | 20.3226456815817 | 0.982865559987366 |
| HFpEFmeta | GCST90274780 | CXCL10 | Weighted_mode | 9 | -0.0984930152338906 | 0.112504583682789 | 0.381324862461268 | 0.906202022201338 | 0.727-1.130 | 11.4494071547075 | 8 | 0.177511707521594 | 0.0062107793345598 | 0.692010430833548 | 96.4708275170238 | 25.2022885043302 | 20.3226456815817 | 0.982865559987366 |
| HFpEFmeta | GCST90274781 | CXCL11 | Egger | 16 | 0.268629122142196 | 0.0860919669055701 | 0.0018069288896187 | 1.30816987982303 | 1.105-1.549 | 18.3931407044979 | 15 | 0.242561244384212 | -0.01740240334789 | 0.022390406494365 | 97.166556109927 | 35.6122933278302 | 19.7368986831497 | 0.463382957895263 |
| HFpEFmeta | GCST90274781 | CXCL11 | IVW_FE | 16 | 0.0879090504966987 | 0.0339027968601684 | 0.0095150129090965 | 1.09188881076711 | 1.022-1.167 | 18.3931407044979 | 15 | 0.242561244384212 | -0.01740240334789 | 0.022390406494365 | 97.166556109927 | 35.6122933278302 | 19.7368986831497 | 0.463382957895263 |
| HFpEFmeta | GCST90274781 | CXCL11 | IVW_RE | 16 | 0.0879090504966987 | 0.0375420379585196 | 0.0192004394900272 | 1.09188881076711 | 1.014-1.175 | 18.3931407044979 | 15 | 0.242561244384212 | -0.01740240334789 | 0.022390406494365 | 97.166556109927 | 35.6122933278302 | 19.7368986831497 | 0.463382957895263 |
| HFpEFmeta | GCST90274781 | CXCL11 | Simple_mode | 16 | 0.113304349309474 | 0.0885080645194059 | 0.200489405093248 | 1.11997274401442 | 0.942-1.332 | 18.3931407044979 | 15 | 0.242561244384212 | -0.01740240334789 | 0.022390406494365 | 97.166556109927 | 35.6122933278302 | 19.7368986831497 | 0.463382957895263 |
| HFpEFmeta | GCST90274781 | CXCL11 | Weighted_median | 16 | 0.0962287981298502 | 0.0496650378444734 | 0.0526774000746722 | 1.10101094442302 | 0.999-1.214 | 18.3931407044979 | 15 | 0.242561244384212 | -0.01740240334789 | 0.022390406494365 | 97.166556109927 | 35.6122933278302 | 19.7368986831497 | 0.463382957895263 |
| HFpEFmeta | GCST90274781 | CXCL11 | Weighted_mode | 16 | 0.0962330395749139 | 0.0590014272701373 | 0.102884198154359 | 1.10101561431036 | 0.981-1.236 | 18.3931407044979 | 15 | 0.242561244384212 | -0.01740240334789 | 0.022390406494365 | 97.166556109927 | 35.6122933278302 | 19.7368986831497 | 0.463382957895263 |
| HFpEFmeta | GCST90274782 | CXCL5 | Egger | 10 | 0.0416718188805505 | 0.0416029454862563 | 0.316510009232532 | 1.04255227662847 | 0.961-1.131 | 10.2578820610437 | 9 | 0.330014540383198 | 0.0007106371378686 | 0.906192502450051 | 99.1414147021198 | 104.906917588719 | 19.6788964893437 | 0.793500586116138 |
| HFpEFmeta | GCST90274782 | CXCL5 | IVW_FE | 10 | 0.0451351219264492 | 0.0260268333426294 | 0.0828867768871983 | 1.04616921075785 | 0.994-1.101 | 10.2578820610437 | 9 | 0.330014540383198 | 0.0007106371378686 | 0.906192502450051 | 99.1414147021198 | 104.906917588719 | 19.6788964893437 | 0.793500586116138 |
| HFpEFmeta | GCST90274782 | CXCL5 | IVW_RE | 10 | 0.0451351219264492 | 0.0277861852744578 | 0.104296281211338 | 1.04616921075785 | 0.991-1.105 | 10.2578820610437 | 9 | 0.330014540383198 | 0.0007106371378686 | 0.906192502450051 | 99.1414147021198 | 104.906917588719 | 19.6788964893437 | 0.793500586116138 |
| HFpEFmeta | GCST90274782 | CXCL5 | Simple_mode | 10 | 0.001501482394191 | 0.0688925848656988 | 0.982611847314374 | 1.00150261018326 | 0.875-1.146 | 10.2578820610437 | 9 | 0.330014540383198 | 0.0007106371378686 | 0.906192502450051 | 99.1414147021198 | 104.906917588719 | 19.6788964893437 | 0.793500586116138 |
| HFpEFmeta | GCST90274782 | CXCL5 | Weighted_median | 10 | 0.0480623306346059 | 0.0292352151393366 | 0.100178767559122 | 1.04923605283534 | 0.991-1.111 | 10.2578820610437 | 9 | 0.330014540383198 | 0.0007106371378686 | 0.906192502450051 | 99.1414147021198 | 104.906917588719 | 19.6788964893437 | 0.793500586116138 |
| HFpEFmeta | GCST90274782 | CXCL5 | Weighted_mode | 10 | 0.0513523484566897 | 0.0276409921212428 | 0.0631927274243131 | 1.05269374296091 | 0.997-1.111 | 10.2578820610437 | 9 | 0.330014540383198 | 0.0007106371378686 | 0.906192502450051 | 99.1414147021198 | 104.906917588719 | 19.6788964893437 | 0.793500586116138 |
| HFpEFmeta | GCST90274783 | CXCL6 | Egger | 7 | 0.154613704595842 | 0.311505001131257 | 0.619651577553459 | 1.16720698731128 | 0.634-2.149 | 7.97704079705147 | 6 | 0.23979018735529 | -0.011934885561929 | 0.625063502022242 | 96.540633136031 | 24.954107839007 | 19.5275116257295 | 0.982865559987366 |
| HFpEFmeta | GCST90274783 | CXCL6 | IVW_FE | 7 | 0.0063331534653117 | 0.0571178401991316 | 0.911712514200969 | 1.00635325028473 | 0.900-1.126 | 7.97704079705147 | 6 | 0.23979018735529 | -0.011934885561929 | 0.625063502022242 | 96.540633136031 | 24.954107839007 | 19.5275116257295 | 0.982865559987366 |
| HFpEFmeta | GCST90274783 | CXCL6 | IVW_RE | 7 | 0.0063331534653117 | 0.0658592921233929 | 0.923392004379658 | 1.00635325028473 | 0.884-1.145 | 7.97704079705147 | 6 | 0.23979018735529 | -0.011934885561929 | 0.625063502022242 | 96.540633136031 | 24.954107839007 | 19.5275116257295 | 0.982865559987366 |
| HFpEFmeta | GCST90274783 | CXCL6 | Simple_mode | 7 | -0.0326067668071055 | 0.116578342450598 | 0.779708965541202 | 0.967919102682252 | 0.770-1.216 | 7.97704079705147 | 6 | 0.23979018735529 | -0.011934885561929 | 0.625063502022242 | 96.540633136031 | 24.954107839007 | 19.5275116257295 | 0.982865559987366 |
| HFpEFmeta | GCST90274783 | CXCL6 | Weighted_median | 7 | 0.0207754891297881 | 0.0768898623596566 | 0.787007910252789 | 1.02099280192153 | 0.878-1.187 | 7.97704079705147 | 6 | 0.23979018735529 | -0.011934885561929 | 0.625063502022242 | 96.540633136031 | 24.954107839007 | 19.5275116257295 | 0.982865559987366 |
| HFpEFmeta | GCST90274783 | CXCL6 | Weighted_mode | 7 | -0.0024646948722612 | 0.11752876534015 | 0.983268795110014 | 0.997538339994293 | 0.792-1.256 | 7.97704079705147 | 6 | 0.23979018735529 | -0.011934885561929 | 0.625063502022242 | 96.540633136031 | 24.954107839007 | 19.5275116257295 | 0.982865559987366 |
| HFpEFmeta | GCST90274817 | CXCL8 | Egger | 15 | -0.0508353178340397 | 0.0868780508374138 | 0.558457491681164 | 0.950435177368745 | 0.802-1.127 | 14.9697986194011 | 14 | 0.380222346516411 | 0.0057690601373234 | 0.465718438772016 | 95.8713648835197 | 25.1558662366469 | 19.6224093159788 | 0.982865559987366 |
| HFpEFmeta | GCST90274817 | CXCL8 | IVW_FE | 15 | 0.0057410615236082 | 0.037218770214155 | 0.877411216826716 | 1.005757573 | 0.935-1.082 | 14.9697986194011 | 14 | 0.380222346516411 | 0.0057690601373234 | 0.465718438772016 | 95.8713648835197 | 25.1558662366469 | 19.6224093159788 | 0.982865559987366 |
| HFpEFmeta | GCST90274817 | CXCL8 | IVW_RE | 15 | 0.0057410615236082 | 0.0384862839930351 | 0.881418209418795 | 1.005757573 | 0.933-1.085 | 14.9697986194011 | 14 | 0.380222346516411 | 0.0057690601373234 | 0.465718438772016 | 95.8713648835197 | 25.1558662366469 | 19.6224093159788 | 0.982865559987366 |
| HFpEFmeta | GCST90274817 | CXCL8 | Simple_mode | 15 | -0.039239812218277 | 0.0828899643141839 | 0.63593038472989 | 0.96152009722826 | 0.817-1.131 | 14.9697986194011 | 14 | 0.380222346516411 | 0.0057690601373234 | 0.465718438772016 | 95.8713648835197 | 25.1558662366469 | 19.6224093159788 | 0.982865559987366 |
| HFpEFmeta | GCST90274817 | CXCL8 | Weighted_median | 15 | -0.0065359277963783 | 0.0532803191590014 | 0.902367959514978 | 0.993485384921627 | 0.895-1.103 | 14.9697986194011 | 14 | 0.380222346516411 | 0.0057690601373234 | 0.465718438772016 | 95.8713648835197 | 25.1558662366469 | 19.6224093159788 | 0.982865559987366 |
| HFpEFmeta | GCST90274817 | CXCL8 | Weighted_mode | 15 | -0.0180933444126988 | 0.0677097225460453 | 0.789300319872687 | 0.982069357392299 | 0.860-1.121 | 14.9697986194011 | 14 | 0.380222346516411 | 0.0057690601373234 | 0.465718438772016 | 95.8713648835197 | 25.1558662366469 | 19.6224093159788 | 0.982865559987366 |
| HFpEFmeta | GCST90274784 | CXCL9 | Egger | 15 | 0.0035807764586824 | 0.0797205260430788 | 0.964173770527651 | 1.00358719509766 | 0.858-1.173 | 13.7236637780107 | 14 | 0.470494793341464 | -0.0009074177494095 | 0.886479111190173 | 95.5924466689927 | 21.9591768100578 | 19.5374461678513 | 0.982865559987366 |
| HFpEFmeta | GCST90274784 | CXCL9 | IVW_FE | 15 | -0.0062959805426366 | 0.0385815916377442 | 0.870371888233823 | 0.993723797613463 | 0.921-1.072 | 13.7236637780107 | 14 | 0.470494793341464 | -0.0009074177494095 | 0.886479111190173 | 95.5924466689927 | 21.9591768100578 | 19.5374461678513 | 0.982865559987366 |
| HFpEFmeta | GCST90274784 | CXCL9 | IVW_RE | 15 | -0.0062959805426366 | 0.0385815916377442 | 0.870371888233823 | 0.993723797613463 | 0.921-1.072 | 13.7236637780107 | 14 | 0.470494793341464 | -0.0009074177494095 | 0.886479111190173 | 95.5924466689927 | 21.9591768100578 | 19.5374461678513 | 0.982865559987366 |
| HFpEFmeta | GCST90274784 | CXCL9 | Simple_mode | 15 | 0.0434303902440928 | 0.0937777127523705 | 0.643277927638042 | 1.04438729223718 | 0.869-1.255 | 13.7236637780107 | 14 | 0.470494793341464 | -0.0009074177494095 | 0.886479111190173 | 95.5924466689927 | 21.9591768100578 | 19.5374461678513 | 0.982865559987366 |
| HFpEFmeta | GCST90274784 | CXCL9 | Weighted_median | 15 | 0.0086373861704467 | 0.054059881158207 | 0.873058774881211 | 1.00867479602058 | 0.907-1.121 | 13.7236637780107 | 14 | 0.470494793341464 | -0.0009074177494095 | 0.886479111190173 | 95.5924466689927 | 21.9591768100578 | 19.5374461678513 | 0.982865559987366 |
| HFpEFmeta | GCST90274784 | CXCL9 | Weighted_mode | 15 | -0.0059509578031245 | 0.0799306351076329 | 0.940651110260492 | 0.99406671407402 | 0.850-1.163 | 13.7236637780107 | 14 | 0.470494793341464 | -0.0009074177494095 | 0.886479111190173 | 95.5924466689927 | 21.9591768100578 | 19.5374461678513 | 0.982865559987366 |
| HFpEFmeta | GCST90274785 | DNER | Egger | 9 | 0.0821733411306987 | 0.344096422008861 | 0.811253649020952 | 1.08564398027532 | 0.553-2.131 | 2.46082717916593 | 8 | 0.963532599706418 | -0.0042229164779928 | 0.844529619886932 | 95.600276433337 | 22.19767556694 | 20.25 | 0.982865559987366 |
| HFpEFmeta | GCST90274785 | DNER | IVW_FE | 9 | 0.0157078486516408 | 0.0593940159215858 | 0.791418903796543 | 1.01583186540084 | 0.904-1.141 | 2.46082717916593 | 8 | 0.963532599706418 | -0.0042229164779928 | 0.844529619886932 | 95.600276433337 | 22.19767556694 | 20.25 | 0.982865559987366 |
| HFpEFmeta | GCST90274785 | DNER | IVW_RE | 9 | 0.0157078486516408 | 0.0593940159215858 | 0.791418903796543 | 1.01583186540084 | 0.904-1.141 | 2.46082717916593 | 8 | 0.963532599706418 | -0.0042229164779928 | 0.844529619886932 | 95.600276433337 | 22.19767556694 | 20.25 | 0.982865559987366 |
| HFpEFmeta | GCST90274785 | DNER | Simple_mode | 9 | -0.014411539512905 | 0.113702191899755 | 0.899139755554462 | 0.985691809653457 | 0.789-1.232 | 2.46082717916593 | 8 | 0.963532599706418 | -0.0042229164779928 | 0.844529619886932 | 95.600276433337 | 22.19767556694 | 20.25 | 0.982865559987366 |
| HFpEFmeta | GCST90274785 | DNER | Weighted_median | 9 | -0.0079561886507129 | 0.0754281285439423 | 0.915994627218243 | 0.992075378045869 | 0.856-1.150 | 2.46082717916593 | 8 | 0.963532599706418 | -0.0042229164779928 | 0.844529619886932 | 95.600276433337 | 22.19767556694 | 20.25 | 0.982865559987366 |
| HFpEFmeta | GCST90274785 | DNER | Weighted_mode | 9 | -0.0164632066734951 | 0.109330412236246 | 0.880305356484557 | 0.983671571274154 | 0.794-1.219 | 2.46082717916593 | 8 | 0.963532599706418 | -0.0042229164779928 | 0.844529619886932 | 95.600276433337 | 22.19767556694 | 20.25 | 0.982865559987366 |
| HFpEFmeta | GCST90274758 | EIF4EBP1 | Egger | 6 | 0.0686210362688638 | 0.148517710315376 | 0.644053054116496 | 1.07103025061149 | 0.801-1.433 | 3.26293679066776 | 5 | 0.659520644189687 | -0.0061929783838398 | 0.64428337421923 | 97.9660076545059 | 41.9194469442624 | 19.6600213599146 | 0.982865559987366 |
| HFpEFmeta | GCST90274758 | EIF4EBP1 | IVW_FE | 6 | 0.0036873486143985 | 0.0477424713121241 | 0.938437284604162 | 1.00369415524787 | 0.914-1.102 | 3.26293679066776 | 5 | 0.659520644189687 | -0.0061929783838398 | 0.64428337421923 | 97.9660076545059 | 41.9194469442624 | 19.6600213599146 | 0.982865559987366 |
| HFpEFmeta | GCST90274758 | EIF4EBP1 | IVW_RE | 6 | 0.0036873486143985 | 0.0477424713121241 | 0.938437284604162 | 1.00369415524787 | 0.914-1.102 | 3.26293679066776 | 5 | 0.659520644189687 | -0.0061929783838398 | 0.64428337421923 | 97.9660076545059 | 41.9194469442624 | 19.6600213599146 | 0.982865559987366 |
| HFpEFmeta | GCST90274758 | EIF4EBP1 | Simple_mode | 6 | 0.0206504009014642 | 0.0883464781251914 | 0.815184238904538 | 1.02086509572824 | 0.859-1.214 | 3.26293679066776 | 5 | 0.659520644189687 | -0.0061929783838398 | 0.64428337421923 | 97.9660076545059 | 41.9194469442624 | 19.6600213599146 | 0.982865559987366 |
| HFpEFmeta | GCST90274758 | EIF4EBP1 | Weighted_median | 6 | 0.0299554489606 | 0.0587948038748253 | 0.610407800798198 | 1.03040862715558 | 0.918-1.156 | 3.26293679066776 | 5 | 0.659520644189687 | -0.0061929783838398 | 0.64428337421923 | 97.9660076545059 | 41.9194469442624 | 19.6600213599146 | 0.982865559987366 |
| HFpEFmeta | GCST90274758 | EIF4EBP1 | Weighted_mode | 6 | 0.0360937491296873 | 0.0650674666004214 | 0.579091198026569 | 1.03675303662999 | 0.913-1.178 | 3.26293679066776 | 5 | 0.659520644189687 | -0.0061929783838398 | 0.64428337421923 | 97.9660076545059 | 41.9194469442624 | 19.6600213599146 | 0.982865559987366 |
| HFpEFmeta | GCST90274787 | FGF19 | Egger | 8 | -0.216207920248082 | 0.154929621993515 | 0.162858049048012 | 0.805567790604721 | 0.595-1.091 | 3.27285164358855 | 7 | 0.858666625147241 | 0.0095431743239491 | 0.509904733645966 | 96.5354000020082 | 30.7206809463769 | 19.8767361111111 | 0.463382957895263 |
| HFpEFmeta | GCST90274787 | FGF19 | IVW_FE | 8 | -0.119016839904607 | 0.0474460518781195 | 0.0121256405869496 | 0.887792850289159 | 0.809-0.974 | 3.27285164358855 | 7 | 0.858666625147241 | 0.0095431743239491 | 0.509904733645966 | 96.5354000020082 | 30.7206809463769 | 19.8767361111111 | 0.463382957895263 |
| HFpEFmeta | GCST90274787 | FGF19 | IVW_RE | 8 | -0.119016839904607 | 0.0474460518781195 | 0.0121256405869496 | 0.887792850289159 | 0.809-0.974 | 3.27285164358855 | 7 | 0.858666625147241 | 0.0095431743239491 | 0.509904733645966 | 96.5354000020082 | 30.7206809463769 | 19.8767361111111 | 0.463382957895263 |
| HFpEFmeta | GCST90274787 | FGF19 | Simple_mode | 8 | -0.0689298044363348 | 0.0963058101022697 | 0.47415265136667 | 0.933392197770092 | 0.773-1.127 | 3.27285164358855 | 7 | 0.858666625147241 | 0.0095431743239491 | 0.509904733645966 | 96.5354000020082 | 30.7206809463769 | 19.8767361111111 | 0.463382957895263 |
| HFpEFmeta | GCST90274787 | FGF19 | Weighted_median | 8 | -0.0863973561992247 | 0.0606510599917645 | 0.15430216071442 | 0.91722969189478 | 0.814-1.033 | 3.27285164358855 | 7 | 0.858666625147241 | 0.0095431743239491 | 0.509904733645966 | 96.5354000020082 | 30.7206809463769 | 19.8767361111111 | 0.463382957895263 |
| HFpEFmeta | GCST90274787 | FGF19 | Weighted_mode | 8 | -0.0677799575912239 | 0.0893303813560979 | 0.447998565981219 | 0.934466073121724 | 0.784-1.113 | 3.27285164358855 | 7 | 0.858666625147241 | 0.0095431743239491 | 0.509904733645966 | 96.5354000020082 | 30.7206809463769 | 19.8767361111111 | 0.463382957895263 |
| HFpEFmeta | GCST90274788 | FGF21 | Egger | 9 | -0.231364711771433 | 0.110196192374309 | 0.0357666104743575 | 0.793450032691611 | 0.639-0.985 | 6.22715062237175 | 8 | 0.621804157062491 | 0.0223549483497679 | 0.0348277778845265 | 97.7792526835888 | 40.6148637231968 | 19.5613260663934 | 0.982865559987366 |
| HFpEFmeta | GCST90274788 | FGF21 | IVW_FE | 9 | -0.0155389289774375 | 0.0410374324946115 | 0.704945884181719 | 0.984581177267239 | 0.908-1.067 | 6.22715062237175 | 8 | 0.621804157062491 | 0.0223549483497679 | 0.0348277778845265 | 97.7792526835888 | 40.6148637231968 | 19.5613260663934 | 0.982865559987366 |
| HFpEFmeta | GCST90274788 | FGF21 | IVW_RE | 9 | -0.0155389289774375 | 0.0410374324946115 | 0.704945884181719 | 0.984581177267239 | 0.908-1.067 | 6.22715062237175 | 8 | 0.621804157062491 | 0.0223549483497679 | 0.0348277778845265 | 97.7792526835888 | 40.6148637231968 | 19.5613260663934 | 0.982865559987366 |
| HFpEFmeta | GCST90274788 | FGF21 | Simple_mode | 9 | -0.0041433917495458 | 0.0741364177204497 | 0.955430432660331 | 0.995865180254905 | 0.861-1.152 | 6.22715062237175 | 8 | 0.621804157062491 | 0.0223549483497679 | 0.0348277778845265 | 97.7792526835888 | 40.6148637231968 | 19.5613260663934 | 0.982865559987366 |
| HFpEFmeta | GCST90274788 | FGF21 | Weighted_median | 9 | -0.061066544399851 | 0.0519715859653532 | 0.239995247799565 | 0.940760635341163 | 0.850-1.042 | 6.22715062237175 | 8 | 0.621804157062491 | 0.0223549483497679 | 0.0348277778845265 | 97.7792526835888 | 40.6148637231968 | 19.5613260663934 | 0.982865559987366 |
| HFpEFmeta | GCST90274788 | FGF21 | Weighted_mode | 9 | -0.0546921945424303 | 0.0563169945989636 | 0.331474072404089 | 0.946776526089122 | 0.848-1.057 | 6.22715062237175 | 8 | 0.621804157062491 | 0.0223549483497679 | 0.0348277778845265 | 97.7792526835888 | 40.6148637231968 | 19.5613260663934 | 0.982865559987366 |
| HFpEFmeta | GCST90274789 | FGF23 | Egger | 11 | 0.093430924286035 | 0.195428610382153 | 0.632591757826321 | 1.09793476009443 | 0.749-1.610 | 10.0110305535602 | 10 | 0.439526068284306 | -0.0045168796196433 | 0.755404623973561 | 96.5661695267837 | 26.6937069441501 | 19.6020421436004 | 0.919255199544055 |
| HFpEFmeta | GCST90274789 | FGF23 | IVW_FE | 11 | 0.0346429845826571 | 0.048418422539649 | 0.474305202304302 | 1.03525004258927 | 0.942-1.138 | 10.0110305535602 | 10 | 0.439526068284306 | -0.0045168796196433 | 0.755404623973561 | 96.5661695267837 | 26.6937069441501 | 19.6020421436004 | 0.919255199544055 |
| HFpEFmeta | GCST90274789 | FGF23 | IVW_RE | 11 | 0.0346429845826571 | 0.0484451192798388 | 0.474548787177166 | 1.03525004258927 | 0.941-1.138 | 10.0110305535602 | 10 | 0.439526068284306 | -0.0045168796196433 | 0.755404623973561 | 96.5661695267837 | 26.6937069441501 | 19.6020421436004 | 0.919255199544055 |
| HFpEFmeta | GCST90274789 | FGF23 | Simple_mode | 11 | 0.122166100748805 | 0.112593874891702 | 0.2779147852651 | 1.1299417703681 | 0.906-1.409 | 10.0110305535602 | 10 | 0.439526068284306 | -0.0045168796196433 | 0.755404623973561 | 96.5661695267837 | 26.6937069441501 | 19.6020421436004 | 0.919255199544055 |
| HFpEFmeta | GCST90274789 | FGF23 | Weighted_median | 11 | 0.0865187803469754 | 0.0664677486823991 | 0.193030732321699 | 1.09037184508708 | 0.957-1.242 | 10.0110305535602 | 10 | 0.439526068284306 | -0.0045168796196433 | 0.755404623973561 | 96.5661695267837 | 26.6937069441501 | 19.6020421436004 | 0.919255199544055 |
| HFpEFmeta | GCST90274789 | FGF23 | Weighted_mode | 11 | 0.113436722556497 | 0.0886141403855434 | 0.200502978757904 | 1.12012100825602 | 0.942-1.333 | 10.0110305535602 | 10 | 0.439526068284306 | -0.0045168796196433 | 0.755404623973561 | 96.5661695267837 | 26.6937069441501 | 19.6020421436004 | 0.919255199544055 |
| HFpEFmeta | GCST90274790 | FGF5 | Egger | 15 | 0.0630279368916504 | 0.0360263009560771 | 0.0802049961605309 | 1.06505659318633 | 0.992-1.143 | 33.9184451854352 | 14 | 0.0021197782209598 | -0.0062964288965901 | 0.325987573198482 | 99.2989259480094 | 137.040837207838 | 19.5350504049881 | 0.793500586116138 |
| HFpEFmeta | GCST90274790 | FGF5 | IVW_FE | 15 | 0.0388102097418789 | 0.0168545549062459 | 0.0212983133768227 | 1.03957316406694 | 1.006-1.074 | 33.9184451854352 | 14 | 0.0021197782209598 | -0.0062964288965901 | 0.325987573198482 | 99.2989259480094 | 137.040837207838 | 19.5350504049881 | 0.793500586116138 |
| HFpEFmeta | GCST90274790 | FGF5 | IVW_RE | 15 | 0.0388102097418789 | 0.0262344061842435 | 0.139043324348321 | 1.03957316406694 | 0.987-1.094 | 33.9184451854352 | 14 | 0.0021197782209598 | -0.0062964288965901 | 0.325987573198482 | 99.2989259480094 | 137.040837207838 | 19.5350504049881 | 0.793500586116138 |
| HFpEFmeta | GCST90274790 | FGF5 | Simple_mode | 15 | -0.111448705990043 | 0.0985997731004647 | 0.258343928635312 | 0.894537274630362 | 0.737-1.085 | 33.9184451854352 | 14 | 0.0021197782209598 | -0.0062964288965901 | 0.325987573198482 | 99.2989259480094 | 137.040837207838 | 19.5350504049881 | 0.793500586116138 |
| HFpEFmeta | GCST90274790 | FGF5 | Weighted_median | 15 | 0.0538198331957655 | 0.0190925301299404 | 0.0048189314436803 | 1.05529445599692 | 1.017-1.096 | 33.9184451854352 | 14 | 0.0021197782209598 | -0.0062964288965901 | 0.325987573198482 | 99.2989259480094 | 137.040837207838 | 19.5350504049881 | 0.793500586116138 |
| HFpEFmeta | GCST90274790 | FGF5 | Weighted_mode | 15 | 0.0575482205932625 | 0.0186462506942071 | 0.0020265337387406 | 1.0592363464283 | 1.021-1.099 | 33.9184451854352 | 14 | 0.0021197782209598 | -0.0062964288965901 | 0.325987573198482 | 99.2989259480094 | 137.040837207838 | 19.5350504049881 | 0.793500586116138 |
| HFpEFmeta | GCST90274791 | FLT3LG | Egger | 18 | 0.113373814600647 | 0.0940170928015432 | 0.227861783205157 | 1.12005054594942 | 0.932-1.347 | 16.0537407515189 | 17 | 0.520028407109892 | -0.0114789170933941 | 0.15197958053589 | 96.5408675095764 | 27.3157234666124 | 19.7488295184304 | 0.982865559987366 |
| HFpEFmeta | GCST90274791 | FLT3LG | IVW_FE | 18 | -0.0128047628329847 | 0.0328852716566804 | 0.696997409264515 | 0.987276869344254 | 0.926-1.053 | 16.0537407515189 | 17 | 0.520028407109892 | -0.0114789170933941 | 0.15197958053589 | 96.5408675095764 | 27.3157234666124 | 19.7488295184304 | 0.982865559987366 |
| HFpEFmeta | GCST90274791 | FLT3LG | IVW_RE | 18 | -0.0128047628329847 | 0.0328852716566804 | 0.696997409264515 | 0.987276869344254 | 0.926-1.053 | 16.0537407515189 | 17 | 0.520028407109892 | -0.0114789170933941 | 0.15197958053589 | 96.5408675095764 | 27.3157234666124 | 19.7488295184304 | 0.982865559987366 |
| HFpEFmeta | GCST90274791 | FLT3LG | Simple_mode | 18 | -0.0648593053379574 | 0.0821970199976582 | 0.430070364142791 | 0.937199313042529 | 0.798-1.101 | 16.0537407515189 | 17 | 0.520028407109892 | -0.0114789170933941 | 0.15197958053589 | 96.5408675095764 | 27.3157234666124 | 19.7488295184304 | 0.982865559987366 |
| HFpEFmeta | GCST90274791 | FLT3LG | Weighted_median | 18 | -0.0501902163116703 | 0.0488163881428762 | 0.303882676451986 | 0.95104850235575 | 0.864-1.047 | 16.0537407515189 | 17 | 0.520028407109892 | -0.0114789170933941 | 0.15197958053589 | 96.5408675095764 | 27.3157234666124 | 19.7488295184304 | 0.982865559987366 |
| HFpEFmeta | GCST90274791 | FLT3LG | Weighted_mode | 18 | -0.0698821432611659 | 0.0754447133956524 | 0.354305898758331 | 0.932503715276699 | 0.804-1.081 | 16.0537407515189 | 17 | 0.520028407109892 | -0.0114789170933941 | 0.15197958053589 | 96.5408675095764 | 27.3157234666124 | 19.7488295184304 | 0.982865559987366 |
| HFpEFmeta | GCST90274792 | GDNF | Egger | 7 | -0.16082226220984 | 0.262655822810554 | 0.54034407004536 | 0.851443391325913 | 0.509-1.425 | 15.7832854832569 | 6 | 0.0149656575720699 | 0.0189789145336786 | 0.467084767523622 | 97.2442266416913 | 32.4818477897067 | 19.7480476884631 | 0.982865559987366 |
| HFpEFmeta | GCST90274792 | GDNF | IVW_FE | 7 | 0.0189080950074858 | 0.0526327481198517 | 0.719411198323903 | 1.01908798503976 | 0.919-1.130 | 15.7832854832569 | 6 | 0.0149656575720699 | 0.0189789145336786 | 0.467084767523622 | 97.2442266416913 | 32.4818477897067 | 19.7480476884631 | 0.982865559987366 |
| HFpEFmeta | GCST90274792 | GDNF | IVW_RE | 7 | 0.0189080950074858 | 0.0853648589896593 | 0.824705154536286 | 1.01908798503976 | 0.862-1.205 | 15.7832854832569 | 6 | 0.0149656575720699 | 0.0189789145336786 | 0.467084767523622 | 97.2442266416913 | 32.4818477897067 | 19.7480476884631 | 0.982865559987366 |

| outcome | gcst | gene | method | n_iv | beta | se | p | OR | OR_95CI | Q | Q_df | Q_p | egger_intercept | egger_intercept_p | I2_GX | mean_F | min_F | FDR |
|---|---|---|---|---|---|---|---|---|---|---|---|---|---|---|---|---|---|---|
| HFpEFmeta | GCST90274792 | GDNF | Simple_mode | 7 | 0.014429488485326 | 0.122880390547521 | 0.906521606215788 | 1.01453409609347 | 0.797-1.291 | 15.7832854832569 | 6 | 0.0149656575720699 | 0.0189789145336786 | 0.467084767523622 | 97.2442266416913 | 32.4818477897067 | 19.7480476884631 | 0.982865559987366 |
| HFpEFmeta | GCST90274792 | GDNF | Weighted_median | 7 | 0.0218704384123746 | 0.0721793021166739 | 0.761888701553974 | 1.02211134952221 | 0.887-1.177 | 15.7832854832569 | 6 | 0.0149656575720699 | 0.0189789145336786 | 0.467084767523622 | 97.2442266416913 | 32.4818477897067 | 19.7480476884631 | 0.982865559987366 |
| HFpEFmeta | GCST90274792 | GDNF | Weighted_mode | 7 | 0.014429488485326 | 0.0821129431004556 | 0.860508160913896 | 1.01453409609347 | 0.864-1.192 | 15.7832854832569 | 6 | 0.0149656575720699 | 0.0189789145336786 | 0.467084767523622 | 97.2442266416913 | 32.4818477897067 | 19.7480476884631 | 0.982865559987366 |
| HFpEFmeta | GCST90274793 | HGF | Egger | 11 | 0.0795121374575605 | 0.134268463896662 | 0.553724881857962 | 1.08275870138747 | 0.832-1.409 | 6.11653417922167 | 10 | 0.805379322464022 | -0.0066923726439002 | 0.575927834751548 | 96.679099202072 | 27.4905310957257 | 19.8051024246777 | 0.982865559987366 |
| HFpEFmeta | GCST90274793 | HGF | IVW_FE | 11 | 0.0086150146006098 | 0.0442974322465155 | 0.845799171117344 | 1.00865223063435 | 0.925-1.100 | 6.11653417922167 | 10 | 0.805379322464022 | -0.0066923726439002 | 0.575927834751548 | 96.679099202072 | 27.4905310957257 | 19.8051024246777 | 0.982865559987366 |
| HFpEFmeta | GCST90274793 | HGF | IVW_RE | 11 | 0.0086150146006098 | 0.0442974322465155 | 0.845799171117344 | 1.00865223063435 | 0.925-1.100 | 6.11653417922167 | 10 | 0.805379322464022 | -0.0066923726439002 | 0.575927834751548 | 96.679099202072 | 27.4905310957257 | 19.8051024246777 | 0.982865559987366 |
| HFpEFmeta | GCST90274793 | HGF | Simple_mode | 11 | -0.0560061129880331 | 0.09066313012268 | 0.536747678262083 | 0.945533355838641 | 0.792-1.129 | 6.11653417922167 | 10 | 0.805379322464022 | -0.0066923726439002 | 0.575927834751548 | 96.679099202072 | 27.4905310957257 | 19.8051024246777 | 0.982865559987366 |
| HFpEFmeta | GCST90274793 | HGF | Weighted_median | 11 | 0.0333060086805732 | 0.0594937952415 | 0.575600016265284 | 1.03386686307458 | 0.920-1.162 | 6.11653417922167 | 10 | 0.805379322464022 | -0.0066923726439002 | 0.575927834751548 | 96.679099202072 | 27.4905310957257 | 19.8051024246777 | 0.982865559987366 |
| HFpEFmeta | GCST90274793 | HGF | Weighted_mode | 11 | 0.0064895637809594 | 0.0710673975789107 | 0.927241803419997 | 1.00651066662471 | 0.876-1.157 | 6.11653417922167 | 10 | 0.805379322464022 | -0.0066923726439002 | 0.575927834751548 | 96.679099202072 | 27.4905310957257 | 19.8051024246777 | 0.982865559987366 |
| HFpEFmeta | GCST90274794 | IFNG | Egger | 8 | -0.0276773979070869 | 0.0885671707923332 | 0.754659215784185 | 0.972702111928198 | 0.818-1.157 | 7.64856647590542 | 7 | 0.364600047830476 | 0.0037438690863256 | 0.67326058738891 | 95.9375172109148 | 21.5505516680608 | 19.5734063756028 | 0.982865559987366 |
| HFpEFmeta | GCST90274794 | IFNG | IVW_FE | 8 | 0.0040525874653972 | 0.0419813796219048 | 0.923097286022344 | 1.00406081030215 | 0.925-1.090 | 7.64856647590542 | 7 | 0.364600047830476 | 0.0037438690863256 | 0.67326058738891 | 95.9375172109148 | 21.5505516680608 | 19.5734063756028 | 0.982865559987366 |
| HFpEFmeta | GCST90274794 | IFNG | IVW_RE | 8 | 0.0040525874653972 | 0.0438831414141572 | 0.926420337564994 | 1.00406081030215 | 0.921-1.094 | 7.64856647590542 | 7 | 0.364600047830476 | 0.0037438690863256 | 0.67326058738891 | 95.9375172109148 | 21.5505516680608 | 19.5734063756028 | 0.982865559987366 |
| HFpEFmeta | GCST90274794 | IFNG | Simple_mode | 8 | 0.0686601467263276 | 0.0982221450363671 | 0.484533787346578 | 1.0710721399137 | 0.884-1.298 | 7.64856647590542 | 7 | 0.364600047830476 | 0.0037438690863256 | 0.67326058738891 | 95.9375172109148 | 21.5505516680608 | 19.5734063756028 | 0.982865559987366 |
| HFpEFmeta | GCST90274794 | IFNG | Weighted_median | 8 | 0.0362309825506672 | 0.0579783559790062 | 0.532033206672057 | 1.03689532355896 | 0.926-1.162 | 7.64856647590542 | 7 | 0.364600047830476 | 0.0037438690863256 | 0.67326058738891 | 95.9375172109148 | 21.5505516680608 | 19.5734063756028 | 0.982865559987366 |
| HFpEFmeta | GCST90274794 | IFNG | Weighted_mode | 8 | 0.011504979787201 | 0.0704888304875794 | 0.87034753313221 | 1.01157141660745 | 0.881-1.161 | 7.64856647590542 | 7 | 0.364600047830476 | 0.0037438690863256 | 0.67326058738891 | 95.9375172109148 | 21.5505516680608 | 19.5734063756028 | 0.982865559987366 |
| HFpEFmeta | GCST90274795 | IL10 | Egger | 11 | -0.188439672215933 | 0.264617675050659 | 0.476390158185363 | 0.828250468446901 | 0.493-1.391 | 9.0784778214854 | 10 | 0.524672319020249 | 0.0078401785614725 | 0.671356534025484 | 96.1153186489613 | 23.6862406557295 | 19.9132613852785 | 0.793500586116138 |
| HFpEFmeta | GCST90274795 | IL10 | IVW_FE | 11 | -0.078259893547635 | 0.050869105753732 | 0.123937098453299 | 0.924724065492785 | 0.837-1.022 | 9.0784778214854 | 10 | 0.524672319020249 | 0.0078401785614725 | 0.671356534025484 | 96.1153186489613 | 23.6862406557295 | 19.9132613852785 | 0.793500586116138 |
| HFpEFmeta | GCST90274795 | IL10 | IVW_RE | 11 | -0.078259893547635 | 0.050869105753732 | 0.123937098453299 | 0.924724065492785 | 0.837-1.022 | 9.0784778214854 | 10 | 0.524672319020249 | 0.0078401785614725 | 0.671356534025484 | 96.1153186489613 | 23.6862406557295 | 19.9132613852785 | 0.793500586116138 |
| HFpEFmeta | GCST90274795 | IL10 | Simple_mode | 11 | 0.0606430863384769 | 0.127442001151264 | 0.634182307311774 | 1.06251961873579 | 0.828-1.364 | 9.0784778214854 | 10 | 0.524672319020249 | 0.0078401785614725 | 0.671356534025484 | 96.1153186489613 | 23.6862406557295 | 19.9132613852785 | 0.793500586116138 |
| HFpEFmeta | GCST90274795 | IL10 | Weighted_median | 11 | -0.0765169676106865 | 0.0704713171011237 | 0.277572437746642 | 0.926337196426562 | 0.807-1.064 | 9.0784778214854 | 10 | 0.524672319020249 | 0.0078401785614725 | 0.671356534025484 | 96.1153186489613 | 23.6862406557295 | 19.9132613852785 | 0.793500586116138 |
| HFpEFmeta | GCST90274795 | IL10 | Weighted_mode | 11 | 0.0512118046986084 | 0.134180860922162 | 0.70271170848462 | 1.05254580382237 | 0.809-1.369 | 9.0784778214854 | 10 | 0.524672319020249 | 0.0078401785614725 | 0.671356534025484 | 96.1153186489613 | 23.6862406557295 | 19.9132613852785 | 0.793500586116138 |
| HFpEFmeta | GCST90274796 | IL10RA | Egger | 11 | 0.0162971625582841 | 0.0697545405054869 | 0.815267680289357 | 1.01643068567516 | 0.887-1.165 | 5.84235229892171 | 10 | 0.828329580884868 | 0.0046446653700221 | 0.498984824971261 | 95.6442762510565 | 20.8817233272793 | 19.5275116257295 | 0.793500586116138 |
| HFpEFmeta | GCST90274796 | IL10RA | IVW_FE | 11 | 0.0557592586324366 | 0.038194745798149 | 0.144326560697598 | 1.05734310686872 | 0.981-1.140 | 5.84235229892171 | 10 | 0.828329580884868 | 0.0046446653700221 | 0.498984824971261 | 95.6442762510565 | 20.8817233272793 | 19.5275116257295 | 0.793500586116138 |
| HFpEFmeta | GCST90274796 | IL10RA | IVW_RE | 11 | 0.0557592586324366 | 0.038194745798149 | 0.144326560697598 | 1.05734310686872 | 0.981-1.140 | 5.84235229892171 | 10 | 0.828329580884868 | 0.0046446653700221 | 0.498984824971261 | 95.6442762510565 | 20.8817233272793 | 19.5275116257295 | 0.793500586116138 |
| HFpEFmeta | GCST90274796 | IL10RA | Simple_mode | 11 | -0.0024793629122412 | 0.078412714830549 | 0.974775573006594 | 0.997523708169351 | 0.855-1.163 | 5.84235229892171 | 10 | 0.828329580884868 | 0.0046446653700221 | 0.498984824971261 | 95.6442762510565 | 20.8817233272793 | 19.5275116257295 | 0.793500586116138 |
| HFpEFmeta | GCST90274796 | IL10RA | Weighted_median | 11 | 0.0354004023803389 | 0.0549714863988085 | 0.519590000816292 | 1.03603445642358 | 0.930-1.154 | 5.84235229892171 | 10 | 0.828329580884868 | 0.0046446653700221 | 0.498984824971261 | 95.6442762510565 | 20.8817233272793 | 19.5275116257295 | 0.793500586116138 |
| HFpEFmeta | GCST90274796 | IL10RA | Weighted_mode | 11 | 0.0234199394174006 | 0.0572665208446338 | 0.682566157499778 | 1.02369633974039 | 0.915-1.145 | 5.84235229892171 | 10 | 0.828329580884868 | 0.0046446653700221 | 0.498984824971261 | 95.6442762510565 | 20.8817233272793 | 19.5275116257295 | 0.793500586116138 |
| HFpEFmeta | GCST90274797 | IL10RB | Egger | 11 | 0.0323249644165931 | 0.0333556464863159 | 0.332495186936235 | 1.03285309127765 | 0.967-1.103 | 12.5180499706794 | 10 | 0.251879441030243 | -0.0056148465954678 | 0.297300397476511 | 99.3346317653561 | 152.96531754425 | 20.2833470507545 | 0.982865559987366 |
| HFpEFmeta | GCST90274797 | IL10RB | IVW_FE | 11 | 0.0079194938517608 | 0.0213226667426609 | 0.710330704732965 | 1.00795093599033 | 0.967-1.051 | 12.5180499706794 | 10 | 0.251879441030243 | -0.0056148465954678 | 0.297300397476511 | 99.3346317653561 | 152.96531754425 | 20.2833470507545 | 0.982865559987366 |
| HFpEFmeta | GCST90274797 | IL10RB | IVW_RE | 11 | 0.0079194938517608 | 0.0238566720066183 | 0.739918418350132 | 1.00795093599033 | 0.962-1.056 | 12.5180499706794 | 10 | 0.251879441030243 | -0.0056148465954678 | 0.297300397476511 | 99.3346317653561 | 152.96531754425 | 20.2833470507545 | 0.982865559987366 |
| HFpEFmeta | GCST90274797 | IL10RB | Simple_mode | 11 | 0.025620698816672 | 0.0733159821637378 | 0.726747111089632 | 1.02595172995738 | 0.889-1.184 | 12.5180499706794 | 10 | 0.251879441030243 | -0.0056148465954678 | 0.297300397476511 | 99.3346317653561 | 152.96531754425 | 20.2833470507545 | 0.982865559987366 |
| HFpEFmeta | GCST90274797 | IL10RB | Weighted_median | 11 | 0.0200224215125412 | 0.0232758962446359 | 0.389667070535672 | 1.02022421474034 | 0.975-1.068 | 12.5180499706794 | 10 | 0.251879441030243 | -0.0056148465954678 | 0.297300397476511 | 99.3346317653561 | 152.96531754425 | 20.2833470507545 | 0.982865559987366 |
| HFpEFmeta | GCST90274797 | IL10RB | Weighted_mode | 11 | 0.0220296772078035 | 0.0225984034088839 | 0.329642933335551 | 1.02227412226182 | 0.978-1.069 | 12.5180499706794 | 10 | 0.251879441030243 | -0.0056148465954678 | 0.297300397476511 | 99.3346317653561 | 152.96531754425 | 20.2833470507545 | 0.982865559987366 |
| HFpEFmeta | GCST90274798 | IL12B | Egger | 18 | -0.0054937615041661 | 0.0309840611148706 | 0.859265463512592 | 0.994521301606563 | 0.936-1.057 | 21.1724141085132 | 17 | 0.21867296196859 | -0.0048978675940446 | 0.283718492809821 | 99.2164119095586 | 123.299190660618 | 19.7698298700884 | 0.793500586116138 |
| HFpEFmeta | GCST90274798 | IL12B | IVW_FE | 18 | -0.0296756136071257 | 0.0191163337955336 | 0.120573836094407 | 0.970760383938447 | 0.935-1.008 | 21.1724141085132 | 17 | 0.21867296196859 | -0.0048978675940446 | 0.283718492809821 | 99.2164119095586 | 123.299190660618 | 19.7698298700884 | 0.793500586116138 |
| HFpEFmeta | GCST90274798 | IL12B | IVW_RE | 18 | -0.0296756136071257 | 0.0213336582840998 | 0.164218391804156 | 0.970760383938447 | 0.931-1.012 | 21.1724141085132 | 17 | 0.21867296196859 | -0.0048978675940446 | 0.283718492809821 | 99.2164119095586 | 123.299190660618 | 19.7698298700884 | 0.793500586116138 |
| HFpEFmeta | GCST90274798 | IL12B | Simple_mode | 18 | -0.149335252469529 | 0.0700626714032445 | 0.0330518859706456 | 0.861280320137802 | 0.751-0.988 | 21.1724141085132 | 17 | 0.21867296196859 | -0.0048978675940446 | 0.283718492809821 | 99.2164119095586 | 123.299190660618 | 19.7698298700884 | 0.793500586116138 |
| HFpEFmeta | GCST90274798 | IL12B | Weighted_median | 18 | -0.0178735528375261 | 0.0220906241741961 | 0.418456877959847 | 0.982285231686096 | 0.941-1.026 | 21.1724141085132 | 17 | 0.21867296196859 | -0.0048978675940446 | 0.283718492809821 | 99.2164119095586 | 123.299190660618 | 19.7698298700884 | 0.793500586116138 |
| HFpEFmeta | GCST90274798 | IL12B | Weighted_mode | 18 | -0.0189833805773178 | 0.0226477944570892 | 0.401918405326522 | 0.981195669012858 | 0.939-1.026 | 21.1724141085132 | 17 | 0.21867296196859 | -0.0048978675940446 | 0.283718492809821 | 99.2164119095586 | 123.299190660618 | 19.7698298700884 | 0.793500586116138 |
| HFpEFmeta | GCST90274799 | IL13 | Egger | 14 | -0.128627955752615 | 0.0890786757182051 | 0.148744192048853 | 0.879301043593046 | 0.738-1.047 | 9.90000098340922 | 13 | 0.702090488984381 | 0.0083938462166643 | 0.281920239473115 | 94.6716184850263 | 22.3082683523839 | 19.7158340255528 | 0.793500586116138 |
| HFpEFmeta | GCST90274799 | IL13 | IVW_FE | 14 | -0.0413415976778 | 0.0368043651955193 | 0.261318706624144 | 0.959501310540286 | 0.893-1.031 | 9.90000098340922 | 13 | 0.702090488984381 | 0.0083938462166643 | 0.281920239473115 | 94.6716184850263 | 22.3082683523839 | 19.7158340255528 | 0.793500586116138 |
| HFpEFmeta | GCST90274799 | IL13 | IVW_RE | 14 | -0.0413415976778 | 0.0368043651955193 | 0.261318706624144 | 0.959501310540286 | 0.893-1.031 | 9.90000098340922 | 13 | 0.702090488984381 | 0.0083938462166643 | 0.281920239473115 | 94.6716184850263 | 22.3082683523839 | 19.7158340255528 | 0.793500586116138 |
| HFpEFmeta | GCST90274799 | IL13 | Simple_mode | 14 | -0.0661531438300879 | 0.0873937610773882 | 0.449076826729183 | 0.935987512602591 | 0.789-1.111 | 9.90000098340922 | 13 | 0.702090488984381 | 0.0083938462166643 | 0.281920239473115 | 94.6716184850263 | 22.3082683523839 | 19.7158340255528 | 0.793500586116138 |
| HFpEFmeta | GCST90274799 | IL13 | Weighted_median | 14 | -0.0398469643131336 | 0.050932655529907 | 0.434011202326712 | 0.960936485475458 | 0.870-1.062 | 9.90000098340922 | 13 | 0.702090488984381 | 0.0083938462166643 | 0.281920239473115 | 94.6716184850263 | 22.3082683523839 | 19.7158340255528 | 0.793500586116138 |
| HFpEFmeta | GCST90274799 | IL13 | Weighted_mode | 14 | -0.0728541309633068 | 0.0792658851117589 | 0.358037621598268 | 0.929736439893778 | 0.796-1.086 | 9.90000098340922 | 13 | 0.702090488984381 | 0.0083938462166643 | 0.281920239473115 | 94.6716184850263 | 22.3082683523839 | 19.7158340255528 | 0.793500586116138 |
| HFpEFmeta | GCST90274800 | IL15RA | Egger | 9 | -0.0063779333252326 | 0.0352641277414813 | 0.856476060024297 | 0.993642362520078 | 0.927-1.065 | 3.36312135239101 | 8 | 0.909549338706097 | 0.0008376058768421 | 0.897948895751226 | 98.5941052188994 | 113.300591464324 | 20.1390413046792 | 0.982865559987366 |
| HFpEFmeta | GCST90274800 | IL15RA | IVW_FE | 9 | -0.0028741395872437 | 0.0222981526197181 | 0.897440051558291 | 0.997129986797724 | 0.954-1.042 | 3.36312135239101 | 8 | 0.909549338706097 | 0.0008376058768421 | 0.897948895751226 | 98.5941052188994 | 113.300591464324 | 20.1390413046792 | 0.982865559987366 |
| HFpEFmeta | GCST90274800 | IL15RA | IVW_RE | 9 | -0.0028741395872437 | 0.0222981526197181 | 0.897440051558291 | 0.997129986797724 | 0.954-1.042 | 3.36312135239101 | 8 | 0.909549338706097 | 0.0008376058768421 | 0.897948895751226 | 98.5941052188994 | 113.300591464324 | 20.1390413046792 | 0.982865559987366 |
| HFpEFmeta | GCST90274800 | IL15RA | Simple_mode | 9 | 0.0365988135364652 | 0.0612476229335978 | 0.550137004618235 | 1.03727679594237 | 0.920-1.170 | 3.36312135239101 | 8 | 0.909549338706097 | 0.0008376058768421 | 0.897948895751226 | 98.5941052188994 | 113.300591464324 | 20.1390413046792 | 0.982865559987366 |
| HFpEFmeta | GCST90274800 | IL15RA | Weighted_median | 9 | -0.0027482025861502 | 0.0240193224611124 | 0.908907774120919 | 0.997255570265599 | 0.951-1.045 | 3.36312135239101 | 8 | 0.909549338706097 | 0.0008376058768421 | 0.897948895751226 | 98.5941052188994 | 113.300591464324 | 20.1390413046792 | 0.982865559987366 |
| HFpEFmeta | GCST90274800 | IL15RA | Weighted_mode | 9 | -0.0020581554471186 | 0.0251454857286657 | 0.934766076128708 | 0.997943961102492 | 0.950-1.048 | 3.36312135239101 | 8 | 0.909549338706097 | 0.0008376058768421 | 0.897948895751226 | 98.5941052188994 | 113.300591464324 | 20.1390413046792 | 0.982865559987366 |
| HFpEFmeta | GCST90274801 | IL17A | Egger | 9 | -0.141881168998313 | 0.148324640960108 | 0.338790236058665 | 0.867724362914906 | 0.649-1.160 | 5.43400222063967 | 8 | 0.710340511941412 | 0.0162806143793441 | 0.200380977007032 | 95.3209207396522 | 22.4735485823832 | 19.8605860113422 | 0.919255199544055 |
| HFpEFmeta | GCST90274801 | IL17A | IVW_FE | 9 | 0.0369138991192973 | 0.0500290366452189 | 0.460605916194656 | 1.03760367840145 | 0.941-1.145 | 5.43400222063967 | 8 | 0.710340511941412 | 0.0162806143793441 | 0.200380977007032 | 95.3209207396522 | 22.4735485823832 | 19.8605860113422 | 0.919255199544055 |
| HFpEFmeta | GCST90274801 | IL17A | IVW_RE | 9 | 0.0369138991192973 | 0.0500290366452189 | 0.460605916194656 | 1.03760367840145 | 0.941-1.145 | 5.43400222063967 | 8 | 0.710340511941412 | 0.0162806143793441 | 0.200380977007032 | 95.3209207396522 | 22.4735485823832 | 19.8605860113422 | 0.919255199544055 |
| HFpEFmeta | GCST90274801 | IL17A | Simple_mode | 9 | -0.0469542995270293 | 0.103081536477568 | 0.648744964732357 | 0.954131000832033 | 0.780-1.168 | 5.43400222063967 | 8 | 0.710340511941412 | 0.0162806143793441 | 0.200380977007032 | 95.3209207396522 | 22.4735485823832 | 19.8605860113422 | 0.919255199544055 |
| HFpEFmeta | GCST90274801 | IL17A | Weighted_median | 9 | 0.0022969825315473 | 0.0665068978914548 | 0.972448532957208 | 1.00229962261695 | 0.880-1.142 | 5.43400222063967 | 8 | 0.710340511941412 | 0.0162806143793441 | 0.200380977007032 | 95.3209207396522 | 22.4735485823832 | 19.8605860113422 | 0.919255199544055 |
| HFpEFmeta | GCST90274801 | IL17A | Weighted_mode | 9 | -0.0387678702284462 | 0.100110137081318 | 0.698569513366626 | 0.961973986032376 | 0.791-1.171 | 5.43400222063967 | 8 | 0.710340511941412 | 0.0162806143793441 | 0.200380977007032 | 95.3209207396522 | 22.4735485823832 | 19.8605860113422 | 0.919255199544055 |
| HFpEFmeta | GCST90274802 | IL17C | Egger | 16 | -0.0924997530043983 | 0.127388960466131 | 0.467764819358542 | 0.911649436137835 | 0.710-1.170 | 18.3275053267719 | 15 | 0.245839244351506 | 0.0110387820933732 | 0.338222353053737 | 95.8058929988553 | 23.7400279582841 | 19.7291215006127 | 0.921008909087948 |
| HFpEFmeta | GCST90274802 | IL17C | IVW_FE | 16 | 0.0236460379594433 | 0.0351690591705745 | 0.501358715490558 | 1.02392782215823 | 0.956-1.097 | 18.3275053267719 | 15 | 0.245839244351506 | 0.0110387820933732 | 0.338222353053737 | 95.8058929988553 | 23.7400279582841 | 19.7291215006127 | 0.921008909087948 |
| HFpEFmeta | GCST90274802 | IL17C | IVW_RE | 16 | 0.0236460379594433 | 0.0388746773990732 | 0.54301288497677 | 1.02392782215823 | 0.949-1.105 | 18.3275053267719 | 15 | 0.245839244351506 | 0.0110387820933732 | 0.338222353053737 | 95.8058929988553 | 23.7400279582841 | 19.7291215006127 | 0.921008909087948 |
| HFpEFmeta | GCST90274802 | IL17C | Simple_mode | 16 | -0.0391313881155164 | 0.103596385115821 | 0.705631713091151 | 0.961624354834005 | 0.785-1.178 | 18.3275053267719 | 15 | 0.245839244351506 | 0.0110387820933732 | 0.338222353053737 | 95.8058929988553 | 23.7400279582841 | 19.7291215006127 | 0.921008909087948 |
| HFpEFmeta | GCST90274802 | IL17C | Weighted_median | 16 | -0.0328888485933844 | 0.0519158290926295 | 0.526405032319394 | 0.9676461088379 | 0.874-1.071 | 18.3275053267719 | 15 | 0.245839244351506 | 0.0110387820933732 | 0.338222353053737 | 95.8058929988553 | 23.7400279582841 | 19.7291215006127 | 0.921008909087948 |
| HFpEFmeta | GCST90274802 | IL17C | Weighted_mode | 16 | -0.0411230733548023 | 0.0898814408177817 | 0.647293200469709 | 0.959711007825731 | 0.805-1.145 | 18.3275053267719 | 15 | 0.245839244351506 | 0.0110387820933732 | 0.338222353053737 | 95.8058929988553 | 23.7400279582841 | 19.7291215006127 | 0.921008909087948 |
| HFpEFmeta | GCST90274803 | IL18 | Egger | 9 | -0.140929088231716 | 0.162175552561856 | 0.384852078305441 | 0.868550899994138 | 0.632-1.194 | 4.67137211110365 | 8 | 0.792053113488996 | 0.0060115127742708 | 0.632674306079283 | 95.8242614273497 | 23.4320294620091 | 19.69140625 | 0.793500586116138 |
| HFpEFmeta | GCST90274803 | IL18 | IVW_FE | 9 | -0.067514200896615 | 0.0520423593198623 | 0.194530309736794 | 0.934714446738555 | 0.844-1.035 | 4.67137211110365 | 8 | 0.792053113488996 | 0.0060115127742708 | 0.632674306079283 | 95.8242614273497 | 23.4320294620091 | 19.69140625 | 0.793500586116138 |
| HFpEFmeta | GCST90274803 | IL18 | IVW_RE | 9 | -0.067514200896615 | 0.0520423593198623 | 0.194530309736794 | 0.934714446738555 | 0.844-1.035 | 4.67137211110365 | 8 | 0.792053113488996 | 0.0060115127742708 | 0.632674306079283 | 95.8242614273497 | 23.4320294620091 | 19.69140625 | 0.793500586116138 |
| HFpEFmeta | GCST90274803 | IL18 | Simple_mode | 9 | -0.0308347508822933 | 0.10085406663339 | 0.759805419552947 | 0.96963579129671 | 0.796-1.182 | 4.67137211110365 | 8 | 0.792053113488996 | 0.0060115127742708 | 0.632674306079283 | 95.8242614273497 | 23.4320294620091 | 19.69140625 | 0.793500586116138 |
| HFpEFmeta | GCST90274803 | IL18 | Weighted_median | 9 | -0.058745700078993 | 0.0666483428547667 | 0.378086333728109 | 0.942946529898306 | 0.827-1.075 | 4.67137211110365 | 8 | 0.792053113488996 | 0.0060115127742708 | 0.632674306079283 | 95.8242614273497 | 23.4320294620091 | 19.69140625 | 0.793500586116138 |
| HFpEFmeta | GCST90274803 | IL18 | Weighted_mode | 9 | -0.0427855840195025 | 0.0912874369505086 | 0.639290646966494 | 0.958116803598146 | 0.801-1.146 | 4.67137211110365 | 8 | 0.792053113488996 | 0.0060115127742708 | 0.632674306079283 | 95.8242614273497 | 23.4320294620091 | 19.69140625 | 0.793500586116138 |
| HFpEFmeta | GCST90274804 | IL18R1 | Egger | 14 | 0.016617212266429 | 0.0256599475605075 | 0.517247977714932 | 1.01675604608243 | 0.967-1.069 | 17.7695154476493 | 13 | 0.166468524470424 | 0.0062909328778181 | 0.281233819464838 | 99.4878128712087 | 181.774031458346 | 19.7258501783591 | 0.734333773457628 |
| HFpEFmeta | GCST90274804 | IL18R1 | IVW_FE | 14 | 0.0358659111605336 | 0.015853375945433 | 0.0236756859106433 | 1.03651685183057 | 1.005-1.069 | 17.7695154476493 | 13 | 0.166468524470424 | 0.0062909328778181 | 0.281233819464838 | 99.4878128712087 | 181.774031458346 | 19.7258501783591 | 0.734333773457628 |
| HFpEFmeta | GCST90274804 | IL18R1 | IVW_RE | 14 | 0.0358659111605336 | 0.0185347987593747 | 0.0529831751126069 | 1.03651685183057 | 1.000-1.075 | 17.7695154476493 | 13 | 0.166468524470424 | 0.0062909328778181 | 0.281233819464838 | 99.4878128712087 | 181.774031458346 | 19.7258501783591 | 0.734333773457628 |
| HFpEFmeta | GCST90274804 | IL18R1 | Simple_mode | 14 | 0.0775849538897357 | 0.0530382943724206 | 0.14351934247249 | 1.08067403602187 | 0.974-1.199 | 17.7695154476493 | 13 | 0.166468524470424 | 0.0062909328778181 | 0.281233819464838 | 99.4878128712087 | 181.774031458346 | 19.7258501783591 | 0.734333773457628 |
| HFpEFmeta | GCST90274804 | IL18R1 | Weighted_median | 14 | 0.0341707442928418 | 0.0178662933253602 | 0.0558016340794752 | 1.03476127122698 | 0.999-1.072 | 17.7695154476493 | 13 | 0.166468524470424 | 0.0062909328778181 | 0.281233819464838 | 99.4878128712087 | 181.774031458346 | 19.7258501783591 | 0.734333773457628 |
| HFpEFmeta | GCST90274804 | IL18R1 | Weighted_mode | 14 | 0.0351906021102393 | 0.0178058575708783 | 0.0481151789132158 | 1.03581711891432 | 1.000-1.073 | 17.7695154476493 | 13 | 0.166468524470424 | 0.0062909328778181 | 0.281233819464838 | 99.4878128712087 | 181.774031458346 | 19.7258501783591 | 0.734333773457628 |
| HFpEFmeta | GCST90274805 | IL1A | Egger | 13 | -0.0196989879889622 | 0.0601396468010326 | 0.743248830337375 | 0.980493769292114 | 0.871-1.103 | 8.78174433885418 | 12 | 0.721450674350427 | -0.0001226618551031 | 0.986595129962423 | 96.9783147311417 | 32.1739368709855 | 19.6122448979592 | 0.921008909087948 |
| HFpEFmeta | GCST90274805 | IL1A | IVW_FE | 13 | -0.0205645459640332 | 0.0310281133153995 | 0.507476976103147 | 0.97964546227301 | 0.922-1.041 | 8.78174433885418 | 12 | 0.721450674350427 | -0.0001226618551031 | 0.986595129962423 | 96.9783147311417 | 32.1739368709855 | 19.6122448979592 | 0.921008909087948 |
| HFpEFmeta | GCST90274805 | IL1A | IVW_RE | 13 | -0.0205645459640332 | 0.0310281133153995 | 0.507476976103147 | 0.97964546227301 | 0.922-1.041 | 8.78174433885418 | 12 | 0.721450674350427 | -0.0001226618551031 | 0.986595129962423 | 96.9783147311417 | 32.1739368709855 | 19.6122448979592 | 0.921008909087948 |
| HFpEFmeta | GCST90274805 | IL1A | Simple_mode | 13 | -0.053860684510912 | 0.0659886457058727 | 0.41437924113818 | 0.947564107663783 | 0.833-1.078 | 8.78174433885418 | 12 | 0.721450674350427 | -0.0001226618551031 | 0.986595129962423 | 96.9783147311417 | 32.1739368709855 | 19.6122448979592 | 0.921008909087948 |

| outcome | gcst | gene | method | n_iv | beta | se | p | OR | OR_95CI | Q | Q_df | Q_p | egger_intercept | egger_intercept_p | I2_GX | mean_F | min_F | FDR |
|---|---|---|---|---|---|---|---|---|---|---|---|---|---|---|---|---|---|---|
| HFpEFmeta | GCST90274805 | IL1A | Weighted_median | 13 | -0.0272002782905609 | 0.0418745198769475 | 0.515972386490992 | 0.973166317918921 | 0.896-1.056 | 8.78174433885418 | 12 | 0.721450674350427 | -0.0001226618551031 | 0.986595129962423 | 96.9783147311417 | 32.1739368709855 | 19.6122448979592 | 0.921008909087948 |
| HFpEFmeta | GCST90274805 | IL1A | Weighted_mode | 13 | -0.0161282245325284 | 0.0484441340019575 | 0.739191501914298 | 0.984001138879657 | 0.895-1.082 | 8.78174433885418 | 12 | 0.721450674350427 | -0.0001226618551031 | 0.986595129962423 | 96.9783147311417 | 32.1739368709855 | 19.6122448979592 | 0.921008909087948 |
| HFpEFmeta | GCST90274806 | IL2 | Egger | 9 | 0.063190710612087 | 0.195887527711463 | 0.747008269566974 | 1.06522997052073 | 0.726-1.564 | 11.3949230822656 | 8 | 0.180310390977728 | -0.0014416074467723 | 0.939167489387158 | 93.9287503663832 | 22.047323088007 | 19.7470828983472 | 0.919255199544055 |
| HFpEFmeta | GCST90274806 | IL2 | IVW_FE | 9 | 0.0490189193467647 | 0.0488925862844825 | 0.316061671929493 | 1.05024022041098 | 0.954-1.156 | 11.3949230822656 | 8 | 0.180310390977728 | -0.0014416074467723 | 0.939167489387158 | 93.9287503663832 | 22.047323088007 | 19.7470828983472 | 0.919255199544055 |
| HFpEFmeta | GCST90274806 | IL2 | IVW_RE | 9 | 0.0490189193467647 | 0.058351727300074 | 0.400875060195674 | 1.05024022041098 | 0.937-1.177 | 11.3949230822656 | 8 | 0.180310390977728 | -0.0014416074467723 | 0.939167489387158 | 93.9287503663832 | 22.047323088007 | 19.7470828983472 | 0.919255199544055 |
| HFpEFmeta | GCST90274806 | IL2 | Simple_mode | 9 | 0.163028542196722 | 0.130944265091488 | 0.213123519261509 | 1.17707028538066 | 0.911-1.521 | 11.3949230822656 | 8 | 0.180310390977728 | -0.0014416074467723 | 0.939167489387158 | 93.9287503663832 | 22.047323088007 | 19.7470828983472 | 0.919255199544055 |
| HFpEFmeta | GCST90274806 | IL2 | Weighted_median | 9 | 0.101033959296969 | 0.0722115191390431 | 0.161771277101637 | 1.10631421077834 | 0.960-1.275 | 11.3949230822656 | 8 | 0.180310390977728 | -0.0014416074467723 | 0.939167489387158 | 93.9287503663832 | 22.047323088007 | 19.7470828983472 | 0.919255199544055 |
| HFpEFmeta | GCST90274806 | IL2 | Weighted_mode | 9 | 0.171642544505087 | 0.126294187284921 | 0.174124650527627 | 1.18725336711463 | 0.927-1.521 | 11.3949230822656 | 8 | 0.180310390977728 | -0.0014416074467723 | 0.939167489387158 | 93.9287503663832 | 22.047323088007 | 19.7470828983472 | 0.919255199544055 |
| HFpEFmeta | GCST90274807 | IL20 | Egger | 5 | -0.188399025804281 | 0.213349614662722 | 0.377207614833687 | 0.828284134540591 | 0.545-1.258 | 5.23386879668199 | 4 | 0.264131661441819 | -0.003064040761407 | 0.881385842609449 | 93.6622230595252 | 20.6503073892775 | 20.105098855359 | 0.226145106974081 |
| HFpEFmeta | GCST90274807 | IL20 | IVW_FE | 5 | -0.217738024285064 | 0.0629225282566492 | 0.0005393446343345 | 0.804336130600526 | 0.711-0.910 | 5.23386879668199 | 4 | 0.264131661441819 | -0.003064040761407 | 0.881385842609449 | 93.6622230595252 | 20.6503073892775 | 20.105098855359 | 0.226145106974081 |
| HFpEFmeta | GCST90274807 | IL20 | IVW_RE | 5 | -0.217738024285064 | 0.071975979626153 | 0.0024851110656492 | 0.804336130600526 | 0.699-0.926 | 5.23386879668199 | 4 | 0.264131661441819 | -0.003064040761407 | 0.881385842609449 | 93.6622230595252 | 20.6503073892775 | 20.105098855359 | 0.226145106974081 |
| HFpEFmeta | GCST90274807 | IL20 | Simple_mode | 5 | -0.202684286664583 | 0.119582946025367 | 0.0900893924736006 | 0.81653599203735 | 0.646-1.032 | 5.23386879668199 | 4 | 0.264131661441819 | -0.003064040761407 | 0.881385842609449 | 93.6622230595252 | 20.6503073892775 | 20.105098855359 | 0.226145106974081 |
| HFpEFmeta | GCST90274807 | IL20 | Weighted_median | 5 | -0.239770261122916 | 0.0882819455318655 | 0.0066083837659996 | 0.786808600828718 | 0.662-0.935 | 5.23386879668199 | 4 | 0.264131661441819 | -0.003064040761407 | 0.881385842609449 | 93.6622230595252 | 20.6503073892775 | 20.105098855359 | 0.226145106974081 |
| HFpEFmeta | GCST90274807 | IL20 | Weighted_mode | 5 | -0.231189672301312 | 0.106578727689694 | 0.0300681466920662 | 0.793588929920794 | 0.644-0.978 | 5.23386879668199 | 4 | 0.264131661441819 | -0.003064040761407 | 0.881385842609449 | 93.6622230595252 | 20.6503073892775 | 20.105098855359 | 0.226145106974081 |
| HFpEFmeta | GCST90274808 | IL20RA | Egger | 6 | -0.173827234834402 | 0.251676287068164 | 0.48976801708578 | 0.840442084232337 | 0.513-1.376 | 6.68475625234867 | 5 | 0.245160646922541 | 0.0175966889517581 | 0.45790228585576 | 96.2722808495877 | 23.0062336551511 | 19.7858852292488 | 0.982865559987366 |
| HFpEFmeta | GCST90274808 | IL20RA | IVW_FE | 6 | 0.005945055417151 | 0.0565022670862305 | 0.916202829768394 | 1.00596276233125 | 0.901-1.124 | 6.68475625234867 | 5 | 0.245160646922541 | 0.0175966889517581 | 0.45790228585576 | 96.2722808495877 | 23.0062336551511 | 19.7858852292488 | 0.982865559987366 |
| HFpEFmeta | GCST90274808 | IL20RA | IVW_RE | 6 | 0.005945055417151 | 0.0653316549411509 | 0.927494113573463 | 1.00596276233125 | 0.885-1.143 | 6.68475625234867 | 5 | 0.245160646922541 | 0.0175966889517581 | 0.45790228585576 | 96.2722808495877 | 23.0062336551511 | 19.7858852292488 | 0.982865559987366 |
| HFpEFmeta | GCST90274808 | IL20RA | Simple_mode | 6 | 0.0838957486202079 | 0.112109347908911 | 0.454255968082095 | 1.08751551290611 | 0.873-1.355 | 6.68475625234867 | 5 | 0.245160646922541 | 0.0175966889517581 | 0.45790228585576 | 96.2722808495877 | 23.0062336551511 | 19.7858852292488 | 0.982865559987366 |
| HFpEFmeta | GCST90274808 | IL20RA | Weighted_median | 6 | 0.0504845346981648 | 0.0764197240662538 | 0.50885489315063 | 1.05178059712482 | 0.905-1.222 | 6.68475625234867 | 5 | 0.245160646922541 | 0.0175966889517581 | 0.45790228585576 | 96.2722808495877 | 23.0062336551511 | 19.7858852292488 | 0.982865559987366 |
| HFpEFmeta | GCST90274808 | IL20RA | Weighted_mode | 6 | 0.093212302348486 | 0.0950432637973919 | 0.326723195300994 | 1.09769475370616 | 0.911-1.322 | 6.68475625234867 | 5 | 0.245160646922541 | 0.0175966889517581 | 0.45790228585576 | 96.2722808495877 | 23.0062336551511 | 19.7858852292488 | 0.982865559987366 |
| HFpEFmeta | GCST90274809 | IL22RA1 | Egger | 9 | -0.0706781131945481 | 0.0824139414624788 | 0.391113931387011 | 0.93176176568053 | 0.793-1.095 | 4.76833583926485 | 8 | 0.782025427893005 | 0.0055568364836391 | 0.537376366111158 | 95.6358003519124 | 21.3950289761688 | 19.9019935903478 | 0.921008909087948 |
| HFpEFmeta | GCST90274809 | IL22RA1 | IVW_FE | 9 | -0.0260277856214187 | 0.0393885034988893 | 0.50874282167275 | 0.974308017478924 | 0.902-1.053 | 4.76833583926485 | 8 | 0.782025427893005 | 0.0055568364836391 | 0.537376366111158 | 95.6358003519124 | 21.3950289761688 | 19.9019935903478 | 0.921008909087948 |
| HFpEFmeta | GCST90274809 | IL22RA1 | IVW_RE | 9 | -0.0260277856214187 | 0.0393885034988893 | 0.50874282167275 | 0.974308017478924 | 0.902-1.053 | 4.76833583926485 | 8 | 0.782025427893005 | 0.0055568364836391 | 0.537376366111158 | 95.6358003519124 | 21.3950289761688 | 19.9019935903478 | 0.921008909087948 |
| HFpEFmeta | GCST90274809 | IL22RA1 | Simple_mode | 9 | -0.0094503648013154 | 0.0802791447004752 | 0.906290467917558 | 0.99059414956011 | 0.846-1.159 | 4.76833583926485 | 8 | 0.782025427893005 | 0.0055568364836391 | 0.537376366111158 | 95.6358003519124 | 21.3950289761688 | 19.9019935903478 | 0.921008909087948 |
| HFpEFmeta | GCST90274809 | IL22RA1 | Weighted_median | 9 | -0.0193138141082156 | 0.0518044661197309 | 0.709281366900704 | 0.980871502624117 | 0.886-1.086 | 4.76833583926485 | 8 | 0.782025427893005 | 0.0055568364836391 | 0.537376366111158 | 95.6358003519124 | 21.3950289761688 | 19.9019935903478 | 0.921008909087948 |
| HFpEFmeta | GCST90274809 | IL22RA1 | Weighted_mode | 9 | -0.0332495822363977 | 0.0646915112064071 | 0.607272033491071 | 0.967297109283636 | 0.852-1.098 | 4.76833583926485 | 8 | 0.782025427893005 | 0.0055568364836391 | 0.537376366111158 | 95.6358003519124 | 21.3950289761688 | 19.9019935903478 | 0.921008909087948 |
| HFpEFmeta | GCST90274810 | IL24 | Egger | 7 | 0.0432903551749971 | 0.26700688916801 | 0.871201924255985 | 1.0442410516302 | 0.619-1.762 | 2.01135185076578 | 6 | 0.9186516175004 | -0.0106223193717589 | 0.627666857337098 | 96.0413030557733 | 21.7805551000204 | 19.8286851211073 | 0.793500586116138 |
| HFpEFmeta | GCST90274810 | IL24 | IVW_FE | 7 | -0.083180686808491 | 0.0574284415277696 | 0.147498731488994 | 0.920184866931422 | 0.822-1.030 | 2.01135185076578 | 6 | 0.9186516175004 | -0.0106223193717589 | 0.627666857337098 | 96.0413030557733 | 21.7805551000204 | 19.8286851211073 | 0.793500586116138 |
| HFpEFmeta | GCST90274810 | IL24 | IVW_RE | 7 | -0.083180686808491 | 0.0574284415277696 | 0.147498731488994 | 0.920184866931422 | 0.822-1.030 | 2.01135185076578 | 6 | 0.9186516175004 | -0.0106223193717589 | 0.627666857337098 | 96.0413030557733 | 21.7805551000204 | 19.8286851211073 | 0.793500586116138 |
| HFpEFmeta | GCST90274810 | IL24 | Simple_mode | 7 | -0.115624273121807 | 0.101217899027706 | 0.253316750455436 | 0.890809861635603 | 0.731-1.086 | 2.01135185076578 | 6 | 0.9186516175004 | -0.0106223193717589 | 0.627666857337098 | 96.0413030557733 | 21.7805551000204 | 19.8286851211073 | 0.793500586116138 |
| HFpEFmeta | GCST90274810 | IL24 | Weighted_median | 7 | -0.0994586033213571 | 0.0724335606331362 | 0.169720912546062 | 0.905327426641343 | 0.786-1.043 | 2.01135185076578 | 6 | 0.9186516175004 | -0.0106223193717589 | 0.627666857337098 | 96.0413030557733 | 21.7805551000204 | 19.8286851211073 | 0.793500586116138 |
| HFpEFmeta | GCST90274810 | IL24 | Weighted_mode | 7 | -0.110978115972738 | 0.0976143476650095 | 0.255578532622336 | 0.89495833400731 | 0.739-1.084 | 2.01135185076578 | 6 | 0.9186516175004 | -0.0106223193717589 | 0.627666857337098 | 96.0413030557733 | 21.7805551000204 | 19.8286851211073 | 0.793500586116138 |
| HFpEFmeta | GCST90274811 | IL2RB | Egger | 5 | 0.853056642114022 | 0.319588102037715 | 0.0076023604568276 | 2.34680925590178 | 1.254-4.391 | 9.41385805669937 | 4 | 0.0515476852379954 | -0.0493365704301912 | 0.0318831803753432 | 96.2979639017058 | 21.7568268556597 | 19.8185876034257 | 0.793500586116138 |
| HFpEFmeta | GCST90274811 | IL2RB | IVW_FE | 5 | 0.186203374004818 | 0.0670440114426078 | 0.0054807427447439 | 1.20466723346595 | 1.056-1.374 | 9.41385805669937 | 4 | 0.0515476852379954 | -0.0493365704301912 | 0.0318831803753432 | 96.2979639017058 | 21.7568268556597 | 19.8185876034257 | 0.793500586116138 |
| HFpEFmeta | GCST90274811 | IL2RB | IVW_RE | 5 | 0.186203374004818 | 0.102852255192452 | 0.0702343048242192 | 1.20466723346595 | 0.985-1.474 | 9.41385805669937 | 4 | 0.0515476852379954 | -0.0493365704301912 | 0.0318831803753432 | 96.2979639017058 | 21.7568268556597 | 19.8185876034257 | 0.793500586116138 |
| HFpEFmeta | GCST90274811 | IL2RB | Simple_mode | 5 | 0.0440388714837533 | 0.137750368837025 | 0.749195327377012 | 1.04502297569256 | 0.798-1.369 | 9.41385805669937 | 4 | 0.0515476852379954 | -0.0493365704301912 | 0.0318831803753432 | 96.2979639017058 | 21.7568268556597 | 19.8185876034257 | 0.793500586116138 |
| HFpEFmeta | GCST90274811 | IL2RB | Weighted_median | 5 | 0.144782058623583 | 0.099209444549342 | 0.14446670471652 | 1.15578764886593 | 0.952-1.404 | 9.41385805669937 | 4 | 0.0515476852379954 | -0.0493365704301912 | 0.0318831803753432 | 96.2979639017058 | 21.7568268556597 | 19.8185876034257 | 0.793500586116138 |
| HFpEFmeta | GCST90274811 | IL2RB | Weighted_mode | 5 | 0.0440388714837533 | 0.184352468134675 | 0.811195463237965 | 1.04502297569256 | 0.728-1.500 | 9.41385805669937 | 4 | 0.0515476852379954 | -0.0493365704301912 | 0.0318831803753432 | 96.2979639017058 | 21.7568268556597 | 19.8185876034257 | 0.793500586116138 |
| HFpEFmeta | GCST90274812 | IL33 | Egger | 10 | -0.0250090405016518 | 0.0644250338585143 | 0.697876735320515 | 0.975301094777318 | 0.860-1.107 | 6.95106322929163 | 9 | 0.642214546944619 | 0.0072743107643726 | 0.362539344542101 | 95.5959442409342 | 20.9104785183906 | 19.5175861348492 | 0.919255199544055 |
| HFpEFmeta | GCST90274812 | IL33 | IVW_FE | 10 | 0.0246635789846202 | 0.0342716248126358 | 0.471740443329541 | 1.02497024098611 | 0.958-1.096 | 6.95106322929163 | 9 | 0.642214546944619 | 0.0072743107643726 | 0.362539344542101 | 95.5959442409342 | 20.9104785183906 | 19.5175861348492 | 0.919255199544055 |
| HFpEFmeta | GCST90274812 | IL33 | IVW_RE | 10 | 0.0246635789846202 | 0.0342716248126358 | 0.471740443329541 | 1.02497024098611 | 0.958-1.096 | 6.95106322929163 | 9 | 0.642214546944619 | 0.0072743107643726 | 0.362539344542101 | 95.5959442409342 | 20.9104785183906 | 19.5175861348492 | 0.919255199544055 |
| HFpEFmeta | GCST90274812 | IL33 | Simple_mode | 10 | -0.0169362441394912 | 0.0685413982952904 | 0.804834620467696 | 0.983206367804716 | 0.860-1.125 | 6.95106322929163 | 9 | 0.642214546944619 | 0.0072743107643726 | 0.362539344542101 | 95.5959442409342 | 20.9104785183906 | 19.5175861348492 | 0.919255199544055 |
| HFpEFmeta | GCST90274812 | IL33 | Weighted_median | 10 | 0.0136326838515204 | 0.0483039233964659 | 0.777769258637937 | 1.01372603260167 | 0.922-1.114 | 6.95106322929163 | 9 | 0.642214546944619 | 0.0072743107643726 | 0.362539344542101 | 95.5959442409342 | 20.9104785183906 | 19.5175861348492 | 0.919255199544055 |
| HFpEFmeta | GCST90274812 | IL33 | Weighted_mode | 10 | 0.0021718353529234 | 0.0492378028665295 | 0.964817436140543 | 1.00217419549563 | 0.910-1.104 | 6.95106322929163 | 9 | 0.642214546944619 | 0.0072743107643726 | 0.362539344542101 | 95.5959442409342 | 20.9104785183906 | 19.5175861348492 | 0.919255199544055 |
| HFpEFmeta | GCST90274813 | IL4 | Egger | 9 | 0.075349654189913 | 0.105490155812156 | 0.475053202943902 | 1.07826110349192 | 0.877-1.326 | 6.64869057903959 | 8 | 0.574966130098836 | -0.005398669709011 | 0.586228745134644 | 95.8578790229459 | 21.5391862366495 | 19.5722240025637 | 0.982048109355341 |
| HFpEFmeta | GCST90274813 | IL4 | IVW_FE | 9 | 0.0235150452670756 | 0.0453806499109659 | 0.604337298064825 | 1.02379370388046 | 0.937-1.119 | 6.64869057903959 | 8 | 0.574966130098836 | -0.005398669709011 | 0.586228745134644 | 95.8578790229459 | 21.5391862366495 | 19.5722240025637 | 0.982048109355341 |
| HFpEFmeta | GCST90274813 | IL4 | IVW_RE | 9 | 0.0235150452670756 | 0.0453806499109659 | 0.604337298064825 | 1.02379370388046 | 0.937-1.119 | 6.64869057903959 | 8 | 0.574966130098836 | -0.005398669709011 | 0.586228745134644 | 95.8578790229459 | 21.5391862366495 | 19.5722240025637 | 0.982048109355341 |
| HFpEFmeta | GCST90274813 | IL4 | Simple_mode | 9 | -0.0640155159764402 | 0.102707632137476 | 0.533101158660447 | 0.937990445580166 | 0.767-1.147 | 6.64869057903959 | 8 | 0.574966130098836 | -0.005398669709011 | 0.586228745134644 | 95.8578790229459 | 21.5391862366495 | 19.5722240025637 | 0.982048109355341 |
| HFpEFmeta | GCST90274813 | IL4 | Weighted_median | 9 | 0.063454857863205 | 0.0620040890203527 | 0.306119726237738 | 1.06551138525508 | 0.944-1.203 | 6.64869057903959 | 8 | 0.574966130098836 | -0.005398669709011 | 0.586228745134644 | 95.8578790229459 | 21.5391862366495 | 19.5722240025637 | 0.982048109355341 |
| HFpEFmeta | GCST90274813 | IL4 | Weighted_mode | 9 | 0.0648061383728471 | 0.0897487613118262 | 0.470242877005378 | 1.06695216325116 | 0.895-1.272 | 6.64869057903959 | 8 | 0.574966130098836 | -0.005398669709011 | 0.586228745134644 | 95.8578790229459 | 21.5391862366495 | 19.5722240025637 | 0.982048109355341 |
| HFpEFmeta | GCST90274814 | IL5 | Egger | 8 | 0.0377832567540077 | 0.124554222220332 | 0.761624776397512 | 1.03850611929618 | 0.814-1.326 | 7.47904470809092 | 7 | 0.380759545971762 | -0.0072079557806064 | 0.555313496093192 | 95.7018488080156 | 21.2972722717898 | 19.5758501112779 | 0.921008909087948 |
| HFpEFmeta | GCST90274814 | IL5 | IVW_FE | 8 | -0.0292539131081909 | 0.0469373611831368 | 0.53311741110521 | 0.97116984040463 | 0.886-1.065 | 7.47904470809092 | 7 | 0.380759545971762 | -0.0072079557806064 | 0.555313496093192 | 95.7018488080156 | 21.2972722717898 | 19.5758501112779 | 0.921008909087948 |
| HFpEFmeta | GCST90274814 | IL5 | IVW_RE | 8 | -0.0292539131081909 | 0.0485168632318482 | 0.546532759239002 | 0.97116984040463 | 0.883-1.068 | 7.47904470809092 | 7 | 0.380759545971762 | -0.0072079557806064 | 0.555313496093192 | 95.7018488080156 | 21.2972722717898 | 19.5758501112779 | 0.921008909087948 |
| HFpEFmeta | GCST90274814 | IL5 | Simple_mode | 8 | -0.0383445505344608 | 0.0800586500348878 | 0.631970110813036 | 0.962381294770588 | 0.823-1.126 | 7.47904470809092 | 7 | 0.380759545971762 | -0.0072079557806064 | 0.555313496093192 | 95.7018488080156 | 21.2972722717898 | 19.5758501112779 | 0.921008909087948 |
| HFpEFmeta | GCST90274814 | IL5 | Weighted_median | 8 | -0.035113578337753 | 0.062955349609011 | 0.577012591938379 | 0.965495750627401 | 0.853-1.092 | 7.47904470809092 | 7 | 0.380759545971762 | -0.0072079557806064 | 0.555313496093192 | 95.7018488080156 | 21.2972722717898 | 19.5758501112779 | 0.921008909087948 |
| HFpEFmeta | GCST90274814 | IL5 | Weighted_mode | 8 | -0.0314410758017335 | 0.0711223173966885 | 0.658438217283977 | 0.969048055151207 | 0.843-1.114 | 7.47904470809092 | 7 | 0.380759545971762 | -0.0072079557806064 | 0.555313496093192 | 95.7018488080156 | 21.2972722717898 | 19.5758501112779 | 0.921008909087948 |
| HFpEFmeta | GCST90274815 | IL6 | Egger | 7 | -0.0588172197873677 | 0.0909916148416463 | 0.518018633015098 | 0.942879093049035 | 0.789-1.127 | 7.92726315567772 | 6 | 0.243480788940821 | 0.0081394027364312 | 0.481498142872421 | 96.9784851859129 | 47.73514368855 | 20.5424149888722 | 0.982865559987366 |
| HFpEFmeta | GCST90274815 | IL6 | IVW_FE | 7 | -0.0041429071409551 | 0.0394609797232741 | 0.916385777078618 | 0.995865662859844 | 0.922-1.076 | 7.92726315567772 | 6 | 0.243480788940821 | 0.0081394027364312 | 0.481498142872421 | 96.9784851859129 | 47.73514368855 | 20.5424149888722 | 0.982865559987366 |
| HFpEFmeta | GCST90274815 | IL6 | IVW_RE | 7 | -0.0041429071409551 | 0.045357997847486 | 0.927224053725566 | 0.995865662859844 | 0.911-1.088 | 7.92726315567772 | 6 | 0.243480788940821 | 0.0081394027364312 | 0.481498142872421 | 96.9784851859129 | 47.73514368855 | 20.5424149888722 | 0.982865559987366 |
| HFpEFmeta | GCST90274815 | IL6 | Simple_mode | 7 | -0.0582806690831584 | 0.0921353900462288 | 0.527024512092916 | 0.943385131235828 | 0.788-1.130 | 7.92726315567772 | 6 | 0.243480788940821 | 0.0081394027364312 | 0.481498142872421 | 96.9784851859129 | 47.73514368855 | 20.5424149888722 | 0.982865559987366 |
| HFpEFmeta | GCST90274815 | IL6 | Weighted_median | 7 | 0.0179208537867334 | 0.0492664540068566 | 0.716041956819736 | 1.01808239583459 | 0.924-1.121 | 7.92726315567772 | 6 | 0.243480788940821 | 0.0081394027364312 | 0.481498142872421 | 96.9784851859129 | 47.73514368855 | 20.5424149888722 | 0.982865559987366 |
| HFpEFmeta | GCST90274815 | IL6 | Weighted_mode | 7 | 0.0334711523110089 | 0.0497603475160419 | 0.501171844104328 | 1.03403761370053 | 0.938-1.140 | 7.92726315567772 | 6 | 0.243480788940821 | 0.0081394027364312 | 0.481498142872421 | 96.9784851859129 | 47.73514368855 | 20.5424149888722 | 0.982865559987366 |
| HFpEFmeta | GCST90274816 | IL7 | Egger | 12 | -0.243186427450145 | 0.173137736397588 | 0.160145132114036 | 0.78412531766093 | 0.558-1.101 | 8.39451205411072 | 11 | 0.677588603072418 | 0.0192071282802863 | 0.179294949038539 | 95.7307014923447 | 21.7606996104146 | 19.6410123966942 | 0.982865559987366 |
| HFpEFmeta | GCST90274816 | IL7 | IVW_FE | 12 | -0.0193106013852972 | 0.0467484109370934 | 0.679551641121353 | 0.980874653897535 | 0.895-1.075 | 8.39451205411072 | 11 | 0.677588603072418 | 0.0192071282802863 | 0.179294949038539 | 95.7307014923447 | 21.7606996104146 | 19.6410123966942 | 0.982865559987366 |
| HFpEFmeta | GCST90274816 | IL7 | IVW_RE | 12 | -0.0193106013852972 | 0.0467484109370934 | 0.679551641121353 | 0.980874653897535 | 0.895-1.075 | 8.39451205411072 | 11 | 0.677588603072418 | 0.0192071282802863 | 0.179294949038539 | 95.7307014923447 | 21.7606996104146 | 19.6410123966942 | 0.982865559987366 |
| HFpEFmeta | GCST90274816 | IL7 | Simple_mode | 12 | 0.0181442047467898 | 0.110071180396407 | 0.869069408861712 | 1.01830981091086 | 0.821-1.263 | 8.39451205411072 | 11 | 0.677588603072418 | 0.0192071282802863 | 0.179294949038539 | 95.7307014923447 | 21.7606996104146 | 19.6410123966942 | 0.982865559987366 |
| HFpEFmeta | GCST90274816 | IL7 | Weighted_median | 12 | 0.0136370850410892 | 0.0642904173171974 | 0.832015823018352 | 1.01373049421193 | 0.894-1.150 | 8.39451205411072 | 11 | 0.677588603072418 | 0.0192071282802863 | 0.179294949038539 | 95.7307014923447 | 21.7606996104146 | 19.6410123966942 | 0.982865559987366 |
| HFpEFmeta | GCST90274816 | IL7 | Weighted_mode | 12 | 0.0217095009258862 | 0.101394635400026 | 0.830462081125481 | 1.02194686672678 | 0.838-1.247 | 8.39451205411072 | 11 | 0.677588603072418 | 0.0192071282802863 | 0.179294949038539 | 95.7307014923447 | 21.7606996104146 | 19.6410123966942 | 0.982865559987366 |
| HFpEFmeta | GCST90274833 | KITLG | Egger | 31 | 0.0261066485701006 | 0.0451676401870621 | 0.563267818105901 | 1.026450412105 | 0.939-1.121 | 41.7018974807939 | 30 | 0.0758848949512766 | -0.007202455285867 | 0.10755849061418 | 97.6770790831825 | 42.0391627187883 | 19.8321777777778 | 0.793500586116138 |
| HFpEFmeta | GCST90274833 | KITLG | IVW_FE | 31 | -0.0351659124660359 | 0.0211482898307466 | 0.0963474004464255 | 0.965445223571087 | 0.926-1.006 | 41.7018974807939 | 30 | 0.0758848949512766 | -0.007202455285867 | 0.10755849061418 | 97.6770790831825 | 42.0391627187883 | 19.8321777777778 | 0.793500586116138 |
| HFpEFmeta | GCST90274833 | KITLG | IVW_RE | 31 | -0.0351659124660359 | 0.0249340332583835 | 0.158434010028965 | 0.965445223571087 | 0.919-1.014 | 41.7018974807939 | 30 | 0.0758848949512766 | -0.007202455285867 | 0.10755849061418 | 97.6770790831825 | 42.0391627187883 | 19.8321777777778 | 0.793500586116138 |
| HFpEFmeta | GCST90274833 | KITLG | Simple_mode | 31 | 0.0113073856205293 | 0.0494677228107227 | 0.81919452942876 | 1.01137155574268 | 0.918-1.114 | 41.7018974807939 | 30 | 0.0758848949512766 | -0.007202455285867 | 0.10755849061418 | 97.6770790831825 | 42.0391627187883 | 19.8321777777778 | 0.793500586116138 |
| HFpEFmeta | GCST90274833 | KITLG | Weighted_median | 31 | 0.0030659312622148 | 0.0301807644569931 | 0.919085604683161 | 1.00307063603641 | 0.945-1.064 | 41.7018974807939 | 30 | 0.0758848949512766 | -0.007202455285867 | 0.10755849061418 | 97.6770790831825 | 42.0391627187883 | 19.8321777777778 | 0.793500586116138 |
| HFpEFmeta | GCST90274833 | KITLG | Weighted_mode | 31 | 0.0113073856205293 | 0.0301359513222891 | 0.707502434907303 | 1.01137155574268 | 0.953-1.073 | 41.7018974807939 | 30 | 0.0758848949512766 | -0.007202455285867 | 0.10755849061418 | 97.6770790831825 | 42.0391627187883 | 19.8321777777778 | 0.793500586116138 |
| HFpEFmeta | GCST90274819 | LIF | Egger | 11 | -0.0192955317672459 | 0.132232024252451 | 0.883983141161357 | 0.980889435415301 | 0.757-1.271 | 6.24027144616879 | 10 | 0.794688821858836 | 0.0013109441987024 | 0.897660619328875 | 95.2369516493616 | 21.1144994356634 | 19.5636094674556 | 0.982865559987366 |
| HFpEFmeta | GCST90274819 | LIF | IVW_FE | 11 | -0.0032612535456356 | 0.0440852563649211 | 0.941029434846628 | 0.996744058565426 | 0.914-1.087 | 6.24027144616879 | 10 | 0.794688821858836 | 0.0013109441987024 | 0.897660619328875 | 95.2369516493616 | 21.1144994356634 | 19.5636094674556 | 0.982865559987366 |
| HFpEFmeta | GCST90274819 | LIF | IVW_RE | 11 | -0.0032612535456356 | 0.0440852563649211 | 0.941029434846628 | 0.996744058565426 | 0.914-1.087 | 6.24027144616879 | 10 | 0.794688821858836 | 0.0013109441987024 | 0.897660619328875 | 95.2369516493616 | 21.1144994356634 | 19.5636094674556 | 0.982865559987366 |
| HFpEFmeta | GCST90274819 | LIF | Simple_mode | 11 | -0.0052507018212852 | 0.0926125806666493 | 0.954787885567686 | 0.9947630590183 | 0.830-1.193 | 6.24027144616879 | 10 | 0.794688821858836 | 0.0013109441987024 | 0.897660619328875 | 95.2369516493616 | 21.1144994356634 | 19.5636094674556 | 0.982865559987366 |
| HFpEFmeta | GCST90274819 | LIF | Weighted_median | 11 | -0.004715034145382 | 0.0585371619185901 | 0.935801655056582 | 0.995296064178271 | 0.887-1.116 | 6.24027144616879 | 10 | 0.794688821858836 | 0.0013109441987024 | 0.897660619328875 | 95.2369516493616 | 21.1144994356634 | 19.5636094674556 | 0.982865559987366 |

| outcome | gcst | gene | method | n_iv | beta | se | p | OR | OR_95CI | Q | Q_df | Q_p | egger_intercept | egger_intercept_p | I2_GX | mean_F | min_F | FDR |
|---|---|---|---|---|---|---|---|---|---|---|---|---|---|---|---|---|---|---|
| HFpEFmeta | GCST90274819 | LIF | Weighted_mode | 11 | -0.0067796087376482 | 0.0885337622548238 | 0.938960426543082 | 0.993243320962276 | 0.835-1.181 | 6.24027144616879 | 10 | 0.794688821858836 | 0.0013109441987024 | 0.897660619328875 | 95.2369516493616 | 21.1144994356634 | 19.5636094674556 | 0.982865559987366 |
| HFpEFmeta | GCST90274820 | LIFR | Egger | 13 | -0.16630713701369 | 0.0579907620444255 | 0.0041330903056435 | 0.846786114886751 | 0.756-0.949 | 25.76332944983 | 12 | 0.0115923098871813 | 0.0176266518821174 | 0.0043036433236138 | 98.0273550227352 | 46.8564985259006 | 19.571776 | 0.919255199544055 |
| HFpEFmeta | GCST90274820 | LIFR | IVW_FE | 13 | -0.0314832643166315 | 0.0290189091145588 | 0.277956029143507 | 0.969007173315274 | 0.915-1.026 | 25.76332944983 | 12 | 0.0115923098871813 | 0.0176266518821174 | 0.0043036433236138 | 98.0273550227352 | 46.8564985259006 | 19.571776 | 0.919255199544055 |
| HFpEFmeta | GCST90274820 | LIFR | IVW_RE | 13 | -0.0314832643166315 | 0.0425198234753385 | 0.459034678360946 | 0.969007173315274 | 0.892-1.053 | 25.76332944983 | 12 | 0.0115923098871813 | 0.0176266518821174 | 0.0043036433236138 | 98.0273550227352 | 46.8564985259006 | 19.571776 | 0.919255199544055 |
| HFpEFmeta | GCST90274820 | LIFR | Simple_mode | 13 | 0.107576984345458 | 0.143108182083645 | 0.452220714118575 | 1.11357658541131 | 0.841-1.474 | 25.76332944983 | 12 | 0.0115923098871813 | 0.0176266518821174 | 0.0043036433236138 | 98.0273550227352 | 46.8564985259006 | 19.571776 | 0.919255199544055 |
| HFpEFmeta | GCST90274820 | LIFR | Weighted_median | 13 | -0.10350901272457 | 0.0397316946814679 | 0.009182063271619 | 0.901667896220832 | 0.834-0.975 | 25.76332944983 | 12 | 0.0115923098871813 | 0.0176266518821174 | 0.0043036433236138 | 98.0273550227352 | 46.8564985259006 | 19.571776 | 0.919255199544055 |
| HFpEFmeta | GCST90274820 | LIFR | Weighted_mode | 13 | -0.120492292782628 | 0.0370442768244309 | 0.001143317799135 | 0.886483919643315 | 0.824-0.953 | 25.76332944983 | 12 | 0.0115923098871813 | 0.0176266518821174 | 0.0043036433236138 | 98.0273550227352 | 46.8564985259006 | 19.571776 | 0.919255199544055 |
| HFpEFmeta | GCST90274840 | LTA | Egger | 10 | -0.0045285206577744 | 0.0167184013679992 | 0.78649068437542 | 0.995481717631301 | 0.963-1.029 | 8.6917816773711 | 9 | 0.466198015885003 | 0.0026084409378298 | 0.586864535972322 | 99.7102329850978 | 314.928968030996 | 19.69140625 | 0.991842343257619 |
| HFpEFmeta | GCST90274840 | LTA | IVW_FE | 10 | 0.0002318862410142 | 0.013910657652922 | 0.986700133971213 | 1.00023191312871 | 0.973-1.028 | 8.6917816773711 | 9 | 0.466198015885003 | 0.0026084409378298 | 0.586864535972322 | 99.7102329850978 | 314.928968030996 | 19.69140625 | 0.991842343257619 |
| HFpEFmeta | GCST90274840 | LTA | IVW_RE | 10 | 0.0002318862410142 | 0.013910657652922 | 0.986700133971213 | 1.00023191312871 | 0.973-1.028 | 8.6917816773711 | 9 | 0.466198015885003 | 0.0026084409378298 | 0.586864535972322 | 99.7102329850978 | 314.928968030996 | 19.69140625 | 0.991842343257619 |
| HFpEFmeta | GCST90274840 | LTA | Simple_mode | 10 | 0.0939894079264019 | 0.0549025917816226 | 0.0869095223693265 | 1.09854810995312 | 0.986-1.223 | 8.6917816773711 | 9 | 0.466198015885003 | 0.0026084409378298 | 0.586864535972322 | 99.7102329850978 | 314.928968030996 | 19.69140625 | 0.991842343257619 |
| HFpEFmeta | GCST90274840 | LTA | Weighted_median | 10 | -0.0031302410598866 | 0.0146554546822908 | 0.830867729860792 | 0.996874653036761 | 0.969-1.026 | 8.6917816773711 | 9 | 0.466198015885003 | 0.0026084409378298 | 0.586864535972322 | 99.7102329850978 | 314.928968030996 | 19.69140625 | 0.991842343257619 |
| HFpEFmeta | GCST90274840 | LTA | Weighted_mode | 10 | -0.0032756059707548 | 0.0145861050243083 | 0.82231357246156 | 0.996729752973623 | 0.969-1.026 | 8.6917816773711 | 9 | 0.466198015885003 | 0.0026084409378298 | 0.586864535972322 | 99.7102329850978 | 314.928968030996 | 19.69140625 | 0.991842343257619 |
| HFpEFmeta | GCST90274826 | MMP1 | Egger | 13 | -0.0481148205436609 | 0.0950251225761972 | 0.612619464640322 | 0.953024354020593 | 0.791-1.148 | 16.6739608452269 | 12 | 0.162278823427426 | 3.8611586797816E-05 | 0.996416827557481 | 96.669709189588 | 28.0129359778016 | 19.8795296511957 | 0.793500586116138 |
| HFpEFmeta | GCST90274826 | MMP1 | IVW_FE | 13 | -0.0477375565357915 | 0.0360739586570544 | 0.185727457735846 | 0.953383963637605 | 0.888-1.023 | 16.6739608452269 | 12 | 0.162278823427426 | 3.8611586797816E-05 | 0.996416827557481 | 96.669709189588 | 28.0129359778016 | 19.8795296511957 | 0.793500586116138 |
| HFpEFmeta | GCST90274826 | MMP1 | IVW_RE | 13 | -0.0477375565357915 | 0.0425228700134453 | 0.261593599818507 | 0.953383963637605 | 0.877-1.036 | 16.6739608452269 | 12 | 0.162278823427426 | 3.8611586797816E-05 | 0.996416827557481 | 96.669709189588 | 28.0129359778016 | 19.8795296511957 | 0.793500586116138 |
| HFpEFmeta | GCST90274826 | MMP1 | Simple_mode | 13 | -0.0832686334706012 | 0.0767757831031279 | 0.278112596030252 | 0.920103943302385 | 0.792-1.070 | 16.6739608452269 | 12 | 0.162278823427426 | 3.8611586797816E-05 | 0.996416827557481 | 96.669709189588 | 28.0129359778016 | 19.8795296511957 | 0.793500586116138 |
| HFpEFmeta | GCST90274826 | MMP1 | Weighted_median | 13 | -0.0657241957824204 | 0.0504972236592824 | 0.193073415895562 | 0.936389088740256 | 0.848-1.034 | 16.6739608452269 | 12 | 0.162278823427426 | 3.8611586797816E-05 | 0.996416827557481 | 96.669709189588 | 28.0129359778016 | 19.8795296511957 | 0.793500586116138 |
| HFpEFmeta | GCST90274826 | MMP1 | Weighted_mode | 13 | -0.0767637928360101 | 0.0634938546386733 | 0.226664523991066 | 0.926108581254485 | 0.818-1.049 | 16.6739608452269 | 12 | 0.162278823427426 | 3.8611586797816E-05 | 0.996416827557481 | 96.669709189588 | 28.0129359778016 | 19.8795296511957 | 0.793500586116138 |
| HFpEFmeta | GCST90274827 | MMP10 | Egger | 7 | 0.25331946462161 | 0.305462375221411 | 0.406935565687994 | 1.28829477570451 | 0.708-2.344 | 7.54236714778747 | 6 | 0.273582839790182 | -0.0219502764314953 | 0.350420790277846 | 95.9817232208048 | 21.3462086930015 | 19.6410123966942 | 0.982865559987366 |
| HFpEFmeta | GCST90274827 | MMP10 | IVW_FE | 7 | -0.0237277004666607 | 0.0641052287768335 | 0.711280607645699 | 0.976551588098713 | 0.861-1.107 | 7.54236714778747 | 6 | 0.273582839790182 | -0.0219502764314953 | 0.350420790277846 | 95.9817232208048 | 21.3462086930015 | 19.6410123966942 | 0.982865559987366 |
| HFpEFmeta | GCST90274827 | MMP10 | IVW_RE | 7 | -0.0237277004666607 | 0.0718739749324828 | 0.741302312948223 | 0.976551588098713 | 0.848-1.124 | 7.54236714778747 | 6 | 0.273582839790182 | -0.0219502764314953 | 0.350420790277846 | 95.9817232208048 | 21.3462086930015 | 19.6410123966942 | 0.982865559987366 |
| HFpEFmeta | GCST90274827 | MMP10 | Simple_mode | 7 | 0.105794679210166 | 0.138287640170204 | 0.44425158868678 | 1.11159361979442 | 0.848-1.458 | 7.54236714778747 | 6 | 0.273582839790182 | -0.0219502764314953 | 0.350420790277846 | 95.9817232208048 | 21.3462086930015 | 19.6410123966942 | 0.982865559987366 |
| HFpEFmeta | GCST90274827 | MMP10 | Weighted_median | 7 | 0.0255230740123766 | 0.0890839838364668 | 0.774490786587429 | 1.02585157650933 | 0.861-1.222 | 7.54236714778747 | 6 | 0.273582839790182 | -0.0219502764314953 | 0.350420790277846 | 95.9817232208048 | 21.3462086930015 | 19.6410123966942 | 0.982865559987366 |
| HFpEFmeta | GCST90274827 | MMP10 | Weighted_mode | 7 | 0.101567911694486 | 0.136918653398624 | 0.45820119772627 | 1.10690508763961 | 0.846-1.448 | 7.54236714778747 | 6 | 0.273582839790182 | -0.0219502764314953 | 0.350420790277846 | 95.9817232208048 | 21.3462086930015 | 19.6410123966942 | 0.982865559987366 |
| HFpEFmeta | GCST90274762 | NGF | Egger | 13 | 0.0648794097784317 | 0.0857412225869244 | 0.449236417585048 | 1.0670303432 | 0.902-1.262 | 10.78474127234 | 12 | 0.547450991632286 | -0.0033412510994246 | 0.719743850386102 | 95.0841999455464 | 22.4331659717643 | 20.3156507917619 | 0.892728309455753 |
| HFpEFmeta | GCST90274762 | NGF | IVW_FE | 13 | 0.0376102817834998 | 0.0396920068608902 | 0.343357042098366 | 1.03832649926615 | 0.961-1.122 | 10.78474127234 | 12 | 0.547450991632286 | -0.0033412510994246 | 0.719743850386102 | 95.0841999455464 | 22.4331659717643 | 20.3156507917619 | 0.892728309455753 |
| HFpEFmeta | GCST90274762 | NGF | IVW_RE | 13 | 0.0376102817834998 | 0.0396920068608902 | 0.343357042098366 | 1.03832649926615 | 0.961-1.122 | 10.78474127234 | 12 | 0.547450991632286 | -0.0033412510994246 | 0.719743850386102 | 95.0841999455464 | 22.4331659717643 | 20.3156507917619 | 0.892728309455753 |
| HFpEFmeta | GCST90274762 | NGF | Simple_mode | 13 | 0.114993720522282 | 0.108298627488486 | 0.288317107107228 | 1.1218663928148 | 0.907-1.387 | 10.78474127234 | 12 | 0.547450991632286 | -0.0033412510994246 | 0.719743850386102 | 95.0841999455464 | 22.4331659717643 | 20.3156507917619 | 0.892728309455753 |
| HFpEFmeta | GCST90274762 | NGF | Weighted_median | 13 | 0.0577737862564192 | 0.0564622647911279 | 0.306199923306945 | 1.05947530072615 | 0.948-1.183 | 10.78474127234 | 12 | 0.547450991632286 | -0.0033412510994246 | 0.719743850386102 | 95.0841999455464 | 22.4331659717643 | 20.3156507917619 | 0.892728309455753 |
| HFpEFmeta | GCST90274762 | NGF | Weighted_mode | 13 | 0.13160653149039 | 0.0954655173298903 | 0.168025325065082 | 1.14065941739772 | 0.946-1.375 | 10.78474127234 | 12 | 0.547450991632286 | -0.0033412510994246 | 0.719743850386102 | 95.0841999455464 | 22.4331659717643 | 20.3156507917619 | 0.892728309455753 |
| HFpEFmeta | GCST90274828 | NRTN | Egger | 4 | 0.0375143582975491 | 0.230694406278179 | 0.870821618846526 | 1.03822690414562 | 0.661-1.632 | 0.724563563966811 | 3 | 0.867411702716981 | -0.0042792878771275 | 0.807759708699549 | 93.7459780994946 | 21.9616246945877 | 19.7825796391178 | 0.982865559987366 |
| HFpEFmeta | GCST90274828 | NRTN | IVW_FE | 4 | -0.0154735593303882 | 0.0761236743094716 | 0.838925028713968 | 0.984645541094985 | 0.848-1.143 | 0.724563563966811 | 3 | 0.867411702716981 | -0.0042792878771275 | 0.807759708699549 | 93.7459780994946 | 21.9616246945877 | 19.7825796391178 | 0.982865559987366 |
| HFpEFmeta | GCST90274828 | NRTN | IVW_RE | 4 | -0.0154735593303882 | 0.0761236743094716 | 0.838925028713968 | 0.984645541094985 | 0.848-1.143 | 0.724563563966811 | 3 | 0.867411702716981 | -0.0042792878771275 | 0.807759708699549 | 93.7459780994946 | 21.9616246945877 | 19.7825796391178 | 0.982865559987366 |
| HFpEFmeta | GCST90274828 | NRTN | Simple_mode | 4 | 0.0278037754947893 | 0.119038211309815 | 0.815318686525288 | 1.0281939077845 | 0.814-1.298 | 0.724563563966811 | 3 | 0.867411702716981 | -0.0042792878771275 | 0.807759708699549 | 93.7459780994946 | 21.9616246945877 | 19.7825796391178 | 0.982865559987366 |
| HFpEFmeta | GCST90274828 | NRTN | Weighted_median | 4 | -0.0058553085160519 | 0.0907977620911789 | 0.948582166643181 | 0.994161800393921 | 0.832-1.188 | 0.724563563966811 | 3 | 0.867411702716981 | -0.0042792878771275 | 0.807759708699549 | 93.7459780994946 | 21.9616246945877 | 19.7825796391178 | 0.982865559987366 |
| HFpEFmeta | GCST90274828 | NRTN | Weighted_mode | 4 | 0.0305093640971556 | 0.120763727864773 | 0.800548875033633 | 1.0309795441962 | 0.814-1.306 | 0.724563563966811 | 3 | 0.867411702716981 | -0.0042792878771275 | 0.807759708699549 | 93.7459780994946 | 21.9616246945877 | 19.7825796391178 | 0.982865559987366 |
| HFpEFmeta | GCST90274829 | NTF3 | Egger | 12 | -0.109517754886815 | 0.139007316052827 | 0.430780911562418 | 0.896266251114996 | 0.683-1.177 | 11.2754432146288 | 11 | 0.420484456118898 | 0.0159293437464598 | 0.209196692002655 | 94.9683046639034 | 24.0319306032925 | 19.5347321110716 | 0.793500586116138 |
| HFpEFmeta | GCST90274829 | NTF3 | IVW_FE | 12 | 0.0549111754040523 | 0.0466720940738075 | 0.239382667548954 | 1.05644677205012 | 0.964-1.158 | 11.2754432146288 | 11 | 0.420484456118898 | 0.0159293437464598 | 0.209196692002655 | 94.9683046639034 | 24.0319306032925 | 19.5347321110716 | 0.793500586116138 |
| HFpEFmeta | GCST90274829 | NTF3 | IVW_RE | 12 | 0.0549111754040523 | 0.0472528225857399 | 0.245206276972156 | 1.05644677205012 | 0.963-1.159 | 11.2754432146288 | 11 | 0.420484456118898 | 0.0159293437464598 | 0.209196692002655 | 94.9683046639034 | 24.0319306032925 | 19.5347321110716 | 0.793500586116138 |
| HFpEFmeta | GCST90274829 | NTF3 | Simple_mode | 12 | 0.133908586988806 | 0.105494666392482 | 0.20431986918127 | 1.14328830344117 | 0.930-1.406 | 11.2754432146288 | 11 | 0.420484456118898 | 0.0159293437464598 | 0.209196692002655 | 94.9683046639034 | 24.0319306032925 | 19.5347321110716 | 0.793500586116138 |
| HFpEFmeta | GCST90274829 | NTF3 | Weighted_median | 12 | 0.0822730185260437 | 0.0640259863416422 | 0.198794324868535 | 1.08575219983297 | 0.958-1.231 | 11.2754432146288 | 11 | 0.420484456118898 | 0.0159293437464598 | 0.209196692002655 | 94.9683046639034 | 24.0319306032925 | 19.5347321110716 | 0.793500586116138 |
| HFpEFmeta | GCST90274829 | NTF3 | Weighted_mode | 12 | 0.133908586988806 | 0.105561952630839 | 0.204608462995313 | 1.14328830344117 | 0.930-1.406 | 11.2754432146288 | 11 | 0.420484456118898 | 0.0159293437464598 | 0.209196692002655 | 94.9683046639034 | 24.0319306032925 | 19.5347321110716 | 0.793500586116138 |
| HFpEFmeta | GCST90274831 | OSM | Egger | 13 | -0.0262847852018382 | 0.0804424242442366 | 0.743854881889039 | 0.974057652900407 | 0.832-1.140 | 8.61515841714533 | 12 | 0.735401878275201 | 0.0047705954508703 | 0.570239814446492 | 96.6412078202173 | 30.4127506961317 | 20.1197752572989 | 0.982865559987366 |
| HFpEFmeta | GCST90274831 | OSM | IVW_FE | 13 | 0.0145586216864488 | 0.0359834968843294 | 0.685777711412015 | 1.01466511458818 | 0.946-1.089 | 8.61515841714533 | 12 | 0.735401878275201 | 0.0047705954508703 | 0.570239814446492 | 96.6412078202173 | 30.4127506961317 | 20.1197752572989 | 0.982865559987366 |
| HFpEFmeta | GCST90274831 | OSM | IVW_RE | 13 | 0.0145586216864488 | 0.0359834968843294 | 0.685777711412015 | 1.01466511458818 | 0.946-1.089 | 8.61515841714533 | 12 | 0.735401878275201 | 0.0047705954508703 | 0.570239814446492 | 96.6412078202173 | 30.4127506961317 | 20.1197752572989 | 0.982865559987366 |
| HFpEFmeta | GCST90274831 | OSM | Simple_mode | 13 | -0.0194431345012279 | 0.0772828719156861 | 0.801362622530102 | 0.980744664137481 | 0.843-1.141 | 8.61515841714533 | 12 | 0.735401878275201 | 0.0047705954508703 | 0.570239814446492 | 96.6412078202173 | 30.4127506961317 | 20.1197752572989 | 0.982865559987366 |
| HFpEFmeta | GCST90274831 | OSM | Weighted_median | 13 | 0.0053963322623826 | 0.0488178845661197 | 0.911981075165164 | 1.00541091868926 | 0.914-1.106 | 8.61515841714533 | 12 | 0.735401878275201 | 0.0047705954508703 | 0.570239814446492 | 96.6412078202173 | 30.4127506961317 | 20.1197752572989 | 0.982865559987366 |
| HFpEFmeta | GCST90274831 | OSM | Weighted_mode | 13 | 0.0049277714140441 | 0.0711208603298576 | 0.944760945451968 | 1.00493993284765 | 0.874-1.155 | 8.61515841714533 | 12 | 0.735401878275201 | 0.0047705954508703 | 0.570239814446492 | 96.6412078202173 | 30.4127506961317 | 20.1197752572989 | 0.982865559987366 |
| HFpEFmeta | GCST90274847 | PLAU | Egger | 18 | 0.135352637427247 | 0.0725568843616233 | 0.0621156570149277 | 1.14494046203008 | 0.993-1.320 | 21.1959127944217 | 17 | 0.217649440803443 | -0.011501225609329 | 0.0878010763011643 | 95.2907396386814 | 29.4940834250598 | 19.6020421436004 | 0.919255199544055 |
| HFpEFmeta | GCST90274847 | PLAU | IVW_FE | 18 | 0.0234586129442244 | 0.0293942854014083 | 0.424831535843326 | 1.02373593045379 | 0.966-1.084 | 21.1959127944217 | 17 | 0.217649440803443 | -0.011501225609329 | 0.0878010763011643 | 95.2907396386814 | 29.4940834250598 | 19.6020421436004 | 0.919255199544055 |
| HFpEFmeta | GCST90274847 | PLAU | IVW_RE | 18 | 0.0234586129442244 | 0.0328219597028731 | 0.47478015800627 | 1.02373593045379 | 0.960-1.092 | 21.1959127944217 | 17 | 0.217649440803443 | -0.011501225609329 | 0.0878010763011643 | 95.2907396386814 | 29.4940834250598 | 19.6020421436004 | 0.919255199544055 |
| HFpEFmeta | GCST90274847 | PLAU | Simple_mode | 18 | 0.0433733257928534 | 0.0904154147727824 | 0.631432458663834 | 1.04432769654988 | 0.875-1.247 | 21.1959127944217 | 17 | 0.217649440803443 | -0.011501225609329 | 0.0878010763011643 | 95.2907396386814 | 29.4940834250598 | 19.6020421436004 | 0.919255199544055 |
| HFpEFmeta | GCST90274847 | PLAU | Weighted_median | 18 | 0.0441172505546533 | 0.0456389309886173 | 0.333714889389491 | 1.04510488683249 | 0.956-1.143 | 21.1959127944217 | 17 | 0.217649440803443 | -0.011501225609329 | 0.0878010763011643 | 95.2907396386814 | 29.4940834250598 | 19.6020421436004 | 0.919255199544055 |
| HFpEFmeta | GCST90274847 | PLAU | Weighted_mode | 18 | 0.0819512595979152 | 0.0906309536648091 | 0.365873266352265 | 1.08540290556623 | 0.909-1.296 | 21.1959127944217 | 17 | 0.217649440803443 | -0.011501225609329 | 0.0878010763011643 | 95.2907396386814 | 29.4940834250598 | 19.6020421436004 | 0.919255199544055 |
| HFpEFmeta | GCST90274786 | S100A12 | Egger | 10 | -0.0110743409463539 | 0.117448071946538 | 0.924877696061419 | 0.988986753831234 | 0.786-1.245 | 13.2272867246714 | 9 | 0.152588587711799 | 0.006625436287889 | 0.561419973022365 | 97.6746157482161 | 38.9788213653133 | 19.9511111111111 | 0.805346034763762 |
| HFpEFmeta | GCST90274786 | S100A12 | IVW_FE | 10 | 0.0508909973285411 | 0.0389649252551087 | 0.19152807843747 | 1.052208193528 | 0.975-1.136 | 13.2272867246714 | 9 | 0.152588587711799 | 0.006625436287889 | 0.561419973022365 | 97.6746157482161 | 38.9788213653133 | 19.9511111111111 | 0.805346034763762 |
| HFpEFmeta | GCST90274786 | S100A12 | IVW_RE | 10 | 0.0508909973285411 | 0.0472376165686129 | 0.281328176343055 | 1.052208193528 | 0.959-1.154 | 13.2272867246714 | 9 | 0.152588587711799 | 0.006625436287889 | 0.561419973022365 | 97.6746157482161 | 38.9788213653133 | 19.9511111111111 | 0.805346034763762 |
| HFpEFmeta | GCST90274786 | S100A12 | Simple_mode | 10 | 0.113383415400408 | 0.0907829619236908 | 0.211683220719521 | 1.12006129938206 | 0.937-1.338 | 13.2272867246714 | 9 | 0.152588587711799 | 0.006625436287889 | 0.561419973022365 | 97.6746157482161 | 38.9788213653133 | 19.9511111111111 | 0.805346034763762 |
| HFpEFmeta | GCST90274786 | S100A12 | Weighted_median | 10 | 0.0493324848029371 | 0.052197860506155 | 0.344605020128246 | 1.05056959110172 | 0.948-1.164 | 13.2272867246714 | 9 | 0.152588587711799 | 0.006625436287889 | 0.561419973022365 | 97.6746157482161 | 38.9788213653133 | 19.9511111111111 | 0.805346034763762 |
| HFpEFmeta | GCST90274786 | S100A12 | Weighted_mode | 10 | 0.0513237979510785 | 0.0531905902161267 | 0.334593041951419 | 1.05266368845133 | 0.948-1.168 | 13.2272867246714 | 9 | 0.152588587711799 | 0.006625436287889 | 0.561419973022365 | 97.6746157482161 | 38.9788213653133 | 19.9511111111111 | 0.805346034763762 |
| HFpEFmeta | GCST90274834 | SIRT2 | Egger | 5 | -0.156336163273148 | 0.353534976179464 | 0.658338352632384 | 0.855271631129347 | 0.428-1.710 | 1.17851181535792 | 4 | 0.881623677455136 | 0.0113332783369695 | 0.649255787714884 | 94.7497159818234 | 20.6118693831831 | 19.5758501112779 | 0.991842343257619 |
| HFpEFmeta | GCST90274834 | SIRT2 | IVW_FE | 5 | 0.0007690419227364 | 0.0752171862144207 | 0.991842343257619 | 1.0007693377113 | 0.864-1.160 | 1.17851181535792 | 4 | 0.881623677455136 | 0.0113332783369695 | 0.649255787714884 | 94.7497159818234 | 20.6118693831831 | 19.5758501112779 | 0.991842343257619 |
| HFpEFmeta | GCST90274834 | SIRT2 | IVW_RE | 5 | 0.0007690419227364 | 0.0752171862144207 | 0.991842343257619 | 1.0007693377113 | 0.864-1.160 | 1.17851181535792 | 4 | 0.881623677455136 | 0.0113332783369695 | 0.649255787714884 | 94.7497159818234 | 20.6118693831831 | 19.5758501112779 | 0.991842343257619 |
| HFpEFmeta | GCST90274834 | SIRT2 | Simple_mode | 5 | 0.0217499061859591 | 0.126262492521667 | 0.863233570265113 | 1.02198815958993 | 0.798-1.309 | 1.17851181535792 | 4 | 0.881623677455136 | 0.0113332783369695 | 0.649255787714884 | 94.7497159818234 | 20.6118693831831 | 19.5758501112779 | 0.991842343257619 |
| HFpEFmeta | GCST90274834 | SIRT2 | Weighted_median | 5 | 0.0216273724049978 | 0.0948046483816068 | 0.819548556926462 | 1.02186293918866 | 0.849-1.231 | 1.17851181535792 | 4 | 0.881623677455136 | 0.0113332783369695 | 0.649255787714884 | 94.7497159818234 | 20.6118693831831 | 19.5758501112779 | 0.991842343257619 |
| HFpEFmeta | GCST90274834 | SIRT2 | Weighted_mode | 5 | 0.0229082709255578 | 0.130121416980298 | 0.860252273864876 | 1.0231726805595 | 0.793-1.320 | 1.17851181535792 | 4 | 0.881623677455136 | 0.0113332783369695 | 0.649255787714884 | 94.7497159818234 | 20.6118693831831 | 19.5758501112779 | 0.991842343257619 |
| HFpEFmeta | GCST90274835 | SLAMF1 | Egger | 12 | -0.165643930572569 | 0.0735039824324742 | 0.0242253220859248 | 0.847347895159952 | 0.734-0.979 | 16.3558815166115 | 11 | 0.128424658255117 | 0.01656874096063 | 0.0116273591508398 | 97.7020940231487 | 40.6224398912473 | 19.8092429981635 | 0.982865559987366 |
| HFpEFmeta | GCST90274835 | SLAMF1 | IVW_FE | 12 | -0.0026573189578681 | 0.0350782256470431 | 0.939614744365218 | 0.997346208588856 | 0.931-1.068 | 16.3558815166115 | 11 | 0.128424658255117 | 0.01656874096063 | 0.0116273591508398 | 97.7020940231487 | 40.6224398912473 | 19.8092429981635 | 0.982865559987366 |
| HFpEFmeta | GCST90274835 | SLAMF1 | IVW_RE | 12 | -0.0026573189578681 | 0.0427738412016983 | 0.950463398669101 | 0.997346208588856 | 0.917-1.085 | 16.3558815166115 | 11 | 0.128424658255117 | 0.01656874096063 | 0.0116273591508398 | 97.7020940231487 | 40.6224398912473 | 19.8092429981635 | 0.982865559987366 |
| HFpEFmeta | GCST90274835 | SLAMF1 | Simple_mode | 12 | -0.0255160880348089 | 0.0896782982549974 | 0.7760049148531 | 0.974806696115529 | 0.818-1.162 | 16.3558815166115 | 11 | 0.128424658255117 | 0.01656874096063 | 0.0116273591508398 | 97.7020940231487 | 40.6224398912473 | 19.8092429981635 | 0.982865559987366 |
| HFpEFmeta | GCST90274835 | SLAMF1 | Weighted_median | 12 | -0.0560139152590735 | 0.0482147080430609 | 0.245332999510154 | 0.9455259785599 | 0.860-1.039 | 16.3558815166115 | 11 | 0.128424658255117 | 0.01656874096063 | 0.0116273591508398 | 97.7020940231487 | 40.6224398912473 | 19.8092429981635 | 0.982865559987366 |
| HFpEFmeta | GCST90274835 | SLAMF1 | Weighted_mode | 12 | -0.0720370792779937 | 0.0520469984629654 | 0.166334726967131 | 0.930496393037111 | 0.840-1.030 | 16.3558815166115 | 11 | 0.128424658255117 | 0.01656874096063 | 0.0116273591508398 | 97.7020940231487 | 40.6224398912473 | 19.8092429981635 | 0.982865559987366 |
| HFpEFmeta | GCST90274837 | STAMBP | Egger | 6 | -0.147602008347371 | 0.179834565692864 | 0.411779849938549 | 0.862774423639226 | 0.606-1.227 | 9.49694693625546 | 5 | 0.0908102970919539 | 0.0169780532072158 | 0.362979513649765 | 96.1205468220394 | 22.8694197632609 | 19.8739001223705 | 0.991842343257619 |
| HFpEFmeta | GCST90274837 | STAMBP | IVW_FE | 6 | -0.0011211993150468 | 0.0570948518216913 | 0.984332560623561 | 0.998879428994063 | 0.893-1.117 | 9.49694693625546 | 5 | 0.0908102970919539 | 0.0169780532072158 | 0.362979513649765 | 96.1205468220394 | 22.8694197632609 | 19.8739001223705 | 0.991842343257619 |
| HFpEFmeta | GCST90274837 | STAMBP | IVW_RE | 6 | -0.0011211993150468 | 0.0786871750013398 | 0.988631471992945 | 0.998879428994063 | 0.856-1.165 | 9.49694693625546 | 5 | 0.0908102970919539 | 0.0169780532072158 | 0.362979513649765 | 96.1205468220394 | 22.8694197632609 | 19.8739001223705 | 0.991842343257619 |
| HFpEFmeta | GCST90274837 | STAMBP | Simple_mode | 6 | 0.071925432807827 | 0.128629284469707 | 0.576046788503982 | 1.07457521301986 | 0.835-1.383 | 9.49694693625546 | 5 | 0.0908102970919539 | 0.0169780532072158 | 0.362979513649765 | 96.1205468220394 | 22.8694197632609 | 19.8739001223705 | 0.991842343257619 |
| HFpEFmeta | GCST90274837 | STAMBP | Weighted_median | 6 | 0.0254710185450048 | 0.0828545256793378 | 0.758524806832371 | 1.02579817671595 | 0.872-1.207 | 9.49694693625546 | 5 | 0.0908102970919539 | 0.0169780532072158 | 0.362979513649765 | 96.1205468220394 | 22.8694197632609 | 19.8739001223705 | 0.991842343257619 |
| HFpEFmeta | GCST90274837 | STAMBP | Weighted_mode | 6 | 0.0162978392829328 | 0.125278621093969 | 0.896493052677563 | 1.01643137351909 | 0.795-1.299 | 9.49694693625546 | 5 | 0.0908102970919539 | 0.0169780532072158 | 0.362979513649765 | 96.1205468220394 | 22.8694197632609 | 19.8739001223705 | 0.991842343257619 |

| outcome | gcst | gene | method | n_iv | beta | se | p | OR | OR_95CI | Q | Q_df | Q_p | egger_intercept | egger_intercept_p | I2_GX | mean_F | min_F | FDR |
|---|---|---|---|---|---|---|---|---|---|---|---|---|---|---|---|---|---|---|
| HFpEFmeta | GCST90274836 | SULT1A1 | Egger | 14 | -0.131372339200887 | 0.0758065616888709 | 0.0830966821679715 | 0.876891212625569 | 0.756-1.017 | 17.5719247330853 | 13 | 0.17445978108658 | 0.0077534964601243 | 0.378163719442029 | 97.17714490467 | 45.2071578147715 | 20.4939737034332 | 0.463382957895263 |
| HFpEFmeta | GCST90274836 | SULT1A1 | IVW_FE | 14 | -0.0703817197297941 | 0.0263801393565087 | 0.0076308494534253 | 0.932037974709839 | 0.885-0.981 | 17.5719247330853 | 13 | 0.17445978108658 | 0.0077534964601243 | 0.378163719442029 | 97.17714490467 | 45.2071578147715 | 20.4939737034332 | 0.463382957895263 |
| HFpEFmeta | GCST90274836 | SULT1A1 | IVW_RE | 14 | -0.0703817197297941 | 0.0306700918401117 | 0.0217446017881918 | 0.932037974709839 | 0.878-0.990 | 17.5719247330853 | 13 | 0.17445978108658 | 0.0077534964601243 | 0.378163719442029 | 97.17714490467 | 45.2071578147715 | 20.4939737034332 | 0.463382957895263 |
| HFpEFmeta | GCST90274836 | SULT1A1 | Simple_mode | 14 | -0.0899853363847488 | 0.0619553238155528 | 0.146384028941013 | 0.913944586904753 | 0.809-1.032 | 17.5719247330853 | 13 | 0.17445978108658 | 0.0077534964601243 | 0.378163719442029 | 97.17714490467 | 45.2071578147715 | 20.4939737034332 | 0.463382957895263 |
| HFpEFmeta | GCST90274836 | SULT1A1 | Weighted_median | 14 | -0.0849255408968472 | 0.0388934453415186 | 0.0289957881202775 | 0.918580678548641 | 0.851-0.991 | 17.5719247330853 | 13 | 0.17445978108658 | 0.0077534964601243 | 0.378163719442029 | 97.17714490467 | 45.2071578147715 | 20.4939737034332 | 0.463382957895263 |
| HFpEFmeta | GCST90274836 | SULT1A1 | Weighted_mode | 14 | -0.0957849573728911 | 0.0490716287958982 | 0.0509451294965409 | 0.908659395564062 | 0.825-1.000 | 17.5719247330853 | 13 | 0.17445978108658 | 0.0077534964601243 | 0.378163719442029 | 97.17714490467 | 45.2071578147715 | 20.4939737034332 | 0.463382957895263 |
| HFpEFmeta | GCST90274838 | TGFA | Egger | 11 | -0.132041462600117 | 0.136248738953582 | 0.332485009851346 | 0.876304660456397 | 0.671-1.145 | 10.8180200629564 | 10 | 0.371870673585458 | 0.006651947842045 | 0.584315437646573 | 95.5615687188723 | 22.8854633205376 | 19.855936 | 0.793500586116138 |
| HFpEFmeta | GCST90274838 | TGFA | IVW_FE | 11 | -0.0623803448673886 | 0.0449535182082003 | 0.165239613681318 | 0.939525475133305 | 0.860-1.026 | 10.8180200629564 | 10 | 0.371870673585458 | 0.006651947842045 | 0.584315437646573 | 95.5615687188723 | 22.8854633205376 | 19.855936 | 0.793500586116138 |
| HFpEFmeta | GCST90274838 | TGFA | IVW_RE | 11 | -0.0623803448673886 | 0.0467560245469744 | 0.182149132886938 | 0.939525475133305 | 0.857-1.030 | 10.8180200629564 | 10 | 0.371870673585458 | 0.006651947842045 | 0.584315437646573 | 95.5615687188723 | 22.8854633205376 | 19.855936 | 0.793500586116138 |
| HFpEFmeta | GCST90274838 | TGFA | Simple_mode | 11 | -0.0379648473256528 | 0.103060721932964 | 0.712594692977889 | 0.962746783420525 | 0.787-1.178 | 10.8180200629564 | 10 | 0.371870673585458 | 0.006651947842045 | 0.584315437646573 | 95.5615687188723 | 22.8854633205376 | 19.855936 | 0.793500586116138 |
| HFpEFmeta | GCST90274838 | TGFA | Weighted_median | 11 | -0.0499564252698546 | 0.0630020623764455 | 0.427816758316785 | 0.951270874969283 | 0.841-1.076 | 10.8180200629564 | 10 | 0.371870673585458 | 0.006651947842045 | 0.584315437646573 | 95.5615687188723 | 22.8854633205376 | 19.855936 | 0.793500586116138 |
| HFpEFmeta | GCST90274838 | TGFA | Weighted_mode | 11 | -0.0245387584913112 | 0.100631196074212 | 0.807348215738966 | 0.975759869205082 | 0.801-1.189 | 10.8180200629564 | 10 | 0.371870673585458 | 0.006651947842045 | 0.584315437646573 | 95.5615687188723 | 22.8854633205376 | 19.855936 | 0.793500586116138 |
| HFpEFmeta | GCST90274818 | TGFB1 | Egger | 16 | -0.0361845839406886 | 0.130764128855839 | 0.781997848954487 | 0.964462252808635 | 0.746-1.246 | 17.5531231635582 | 15 | 0.286887007923016 | 0.0078334684702381 | 0.458939420660603 | 95.6276261051544 | 21.6038719167864 | 19.5703697206263 | 0.793500586116138 |
| HFpEFmeta | GCST90274818 | TGFB1 | IVW_FE | 16 | 0.0548494596595432 | 0.0406110278992606 | 0.17682197995131 | 1.05638157466292 | 0.976-1.144 | 17.5531231635582 | 15 | 0.286887007923016 | 0.0078334684702381 | 0.458939420660603 | 95.6276261051544 | 21.6038719167864 | 19.5703697206263 | 0.793500586116138 |
| HFpEFmeta | GCST90274818 | TGFB1 | IVW_RE | 16 | 0.0548494596595432 | 0.0439314514878225 | 0.211839323886149 | 1.05638157466292 | 0.969-1.151 | 17.5531231635582 | 15 | 0.286887007923016 | 0.0078334684702381 | 0.458939420660603 | 95.6276261051544 | 21.6038719167864 | 19.5703697206263 | 0.793500586116138 |
| HFpEFmeta | GCST90274818 | TGFB1 | Simple_mode | 16 | 0.129023441462912 | 0.116226227232715 | 0.266953317734698 | 1.13771679359917 | 0.906-1.429 | 17.5531231635582 | 15 | 0.286887007923016 | 0.0078334684702381 | 0.458939420660603 | 95.6276261051544 | 21.6038719167864 | 19.5703697206263 | 0.793500586116138 |
| HFpEFmeta | GCST90274818 | TGFB1 | Weighted_median | 16 | 0.0224051182422915 | 0.0585197348083157 | 0.701820370739065 | 1.02265799797265 | 0.912-1.147 | 17.5531231635582 | 15 | 0.286887007923016 | 0.0078334684702381 | 0.458939420660603 | 95.6276261051544 | 21.6038719167864 | 19.5703697206263 | 0.793500586116138 |
| HFpEFmeta | GCST90274818 | TGFB1 | Weighted_mode | 16 | 0.0106611528181865 | 0.0951071419546368 | 0.910747100283706 | 1.01071818540541 | 0.839-1.218 | 17.5531231635582 | 15 | 0.286887007923016 | 0.0078334684702381 | 0.458939420660603 | 95.6276261051544 | 21.6038719167864 | 19.5703697206263 | 0.793500586116138 |
| HFpEFmeta | GCST90274839 | TNF | Egger | 10 | -0.0779635580335453 | 0.0874209020779466 | 0.372490345018424 | 0.924998134680335 | 0.779-1.098 | 7.89308898772064 | 9 | 0.544955238494059 | 0.0072918844648796 | 0.38665421197063 | 95.5350544071404 | 21.6423557488305 | 19.7894139273356 | 0.982865559987366 |
| HFpEFmeta | GCST90274839 | TNF | IVW_FE | 10 | -0.0115496927022604 | 0.0419158143981544 | 0.782897565178017 | 0.988516748958903 | 0.911-1.073 | 7.89308898772064 | 9 | 0.544955238494059 | 0.0072918844648796 | 0.38665421197063 | 95.5350544071404 | 21.6423557488305 | 19.7894139273356 | 0.982865559987366 |
| HFpEFmeta | GCST90274839 | TNF | IVW_RE | 10 | -0.0115496927022604 | 0.0419158143981544 | 0.782897565178017 | 0.988516748958903 | 0.911-1.073 | 7.89308898772064 | 9 | 0.544955238494059 | 0.0072918844648796 | 0.38665421197063 | 95.5350544071404 | 21.6423557488305 | 19.7894139273356 | 0.982865559987366 |
| HFpEFmeta | GCST90274839 | TNF | Simple_mode | 10 | 0.0076326055278444 | 0.0817557303680417 | 0.925618630664971 | 1.0076618081114 | 0.858-1.183 | 7.89308898772064 | 9 | 0.544955238494059 | 0.0072918844648796 | 0.38665421197063 | 95.5350544071404 | 21.6423557488305 | 19.7894139273356 | 0.982865559987366 |
| HFpEFmeta | GCST90274839 | TNF | Weighted_median | 10 | -0.0006425727042171 | 0.0571257355393901 | 0.99102527042144 | 0.99935763370141 | 0.893-1.118 | 7.89308898772064 | 9 | 0.544955238494059 | 0.0072918844648796 | 0.38665421197063 | 95.5350544071404 | 21.6423557488305 | 19.7894139273356 | 0.982865559987366 |
| HFpEFmeta | GCST90274839 | TNF | Weighted_mode | 10 | 0.0026831377196781 | 0.0749988087283175 | 0.971461179075155 | 1.00268674055527 | 0.866-1.161 | 7.89308898772064 | 9 | 0.544955238494059 | 0.0072918844648796 | 0.38665421197063 | 95.5350544071404 | 21.6423557488305 | 19.7894139273356 | 0.982865559987366 |
| HFpEFmeta | GCST90274830 | TNFRSF11B | Egger | 7 | -0.221806697708711 | 0.113230408610012 | 0.0501248608214377 | 0.80107019807409 | 0.642-1.000 | 5.80421511826615 | 6 | 0.4454757265595 | 0.0139506523341262 | 0.195427103126233 | 96.3273885163238 | 43.6596915888625 | 20.3070020829995 | 0.734333773457628 |
| HFpEFmeta | GCST90274830 | TNFRSF11B | IVW_FE | 7 | -0.0879014666603144 | 0.0460878792290562 | 0.0564872133428945 | 0.915851114146487 | 0.837-1.002 | 5.80421511826615 | 6 | 0.4454757265595 | 0.0139506523341262 | 0.195427103126233 | 96.3273885163238 | 43.6596915888625 | 20.3070020829995 | 0.734333773457628 |
| HFpEFmeta | GCST90274830 | TNFRSF11B | IVW_RE | 7 | -0.0879014666603144 | 0.0460878792290562 | 0.0564872133428945 | 0.915851114146487 | 0.837-1.002 | 5.80421511826615 | 6 | 0.4454757265595 | 0.0139506523341262 | 0.195427103126233 | 96.3273885163238 | 43.6596915888625 | 20.3070020829995 | 0.734333773457628 |
| HFpEFmeta | GCST90274830 | TNFRSF11B | Simple_mode | 7 | -0.124326996478233 | 0.0831698891353515 | 0.134952063108904 | 0.883091026009137 | 0.750-1.039 | 5.80421511826615 | 6 | 0.4454757265595 | 0.0139506523341262 | 0.195427103126233 | 96.3273885163238 | 43.6596915888625 | 20.3070020829995 | 0.734333773457628 |
| HFpEFmeta | GCST90274830 | TNFRSF11B | Weighted_median | 7 | -0.115819723902671 | 0.0572005849770525 | 0.0428879420082547 | 0.890635769166354 | 0.796-0.996 | 5.80421511826615 | 6 | 0.4454757265595 | 0.0139506523341262 | 0.195427103126233 | 96.3273885163238 | 43.6596915888625 | 20.3070020829995 | 0.734333773457628 |
| HFpEFmeta | GCST90274830 | TNFRSF11B | Weighted_mode | 7 | -0.11690801349987 | 0.0600900230613045 | 0.0517090799151683 | 0.889667026755633 | 0.791-1.001 | 5.80421511826615 | 6 | 0.4454757265595 | 0.0139506523341262 | 0.195427103126233 | 96.3273885163238 | 43.6596915888625 | 20.3070020829995 | 0.734333773457628 |
| HFpEFmeta | GCST90274841 | TNFRSF9 | Egger | 15 | 0.0550529804869136 | 0.111885272035402 | 0.622685056510434 | 1.05659659219455 | 0.849-1.316 | 11.8012402409001 | 14 | 0.6222610760293 | -0.0031101562923462 | 0.768716160307047 | 96.4599820974099 | 29.0490838951711 | 19.9100594530321 | 0.919255199544055 |
| HFpEFmeta | GCST90274841 | TNFRSF9 | IVW_FE | 15 | 0.0235699831085357 | 0.0324864857993834 | 0.468125756773842 | 1.02384995044167 | 0.961-1.091 | 11.8012402409001 | 14 | 0.6222610760293 | -0.0031101562923462 | 0.768716160307047 | 96.4599820974099 | 29.0490838951711 | 19.9100594530321 | 0.919255199544055 |
| HFpEFmeta | GCST90274841 | TNFRSF9 | IVW_RE | 15 | 0.0235699831085357 | 0.0324864857993834 | 0.468125756773842 | 1.02384995044167 | 0.961-1.091 | 11.8012402409001 | 14 | 0.6222610760293 | -0.0031101562923462 | 0.768716160307047 | 96.4599820974099 | 29.0490838951711 | 19.9100594530321 | 0.919255199544055 |
| HFpEFmeta | GCST90274841 | TNFRSF9 | Simple_mode | 15 | 0.0183141864425413 | 0.0793526370482022 | 0.817474118920036 | 1.01848291965156 | 0.872-1.190 | 11.8012402409001 | 14 | 0.6222610760293 | -0.0031101562923462 | 0.768716160307047 | 96.4599820974099 | 29.0490838951711 | 19.9100594530321 | 0.919255199544055 |
| HFpEFmeta | GCST90274841 | TNFRSF9 | Weighted_median | 15 | 0.0469074408322252 | 0.0457436942788953 | 0.305155344420191 | 1.04802500026837 | 0.958-1.146 | 11.8012402409001 | 14 | 0.6222610760293 | -0.0031101562923462 | 0.768716160307047 | 96.4599820974099 | 29.0490838951711 | 19.9100594530321 | 0.919255199544055 |
| HFpEFmeta | GCST90274841 | TNFRSF9 | Weighted_mode | 15 | 0.0407382273635146 | 0.0619886752299355 | 0.511059896752323 | 1.04157941286628 | 0.922-1.176 | 11.8012402409001 | 14 | 0.6222610760293 | -0.0031101562923462 | 0.768716160307047 | 96.4599820974099 | 29.0490838951711 | 19.9100594530321 | 0.919255199544055 |
| HFpEFmeta | GCST90274843 | TNFSF10 | Egger | 13 | 0.0394416974013475 | 0.075871923094061 | 0.60317108349725 | 1.04022984901356 | 0.896-1.207 | 18.4939259976826 | 12 | 0.101495532764349 | -0.0062473194819354 | 0.448055854101185 | 95.5593363587366 | 39.7156780050726 | 19.6059503477637 | 0.982865559987366 |
| HFpEFmeta | GCST90274843 | TNFSF10 | IVW_FE | 13 | -0.0091077312154082 | 0.0322469581901177 | 0.777608516732319 | 0.990933618539168 | 0.930-1.056 | 18.4939259976826 | 12 | 0.101495532764349 | -0.0062473194819354 | 0.448055854101185 | 95.5593363587366 | 39.7156780050726 | 19.6059503477637 | 0.982865559987366 |
| HFpEFmeta | GCST90274843 | TNFSF10 | IVW_RE | 13 | -0.0091077312154082 | 0.0400324978727066 | 0.820028405668869 | 0.990933618539168 | 0.916-1.072 | 18.4939259976826 | 12 | 0.101495532764349 | -0.0062473194819354 | 0.448055854101185 | 95.5593363587366 | 39.7156780050726 | 19.6059503477637 | 0.982865559987366 |
| HFpEFmeta | GCST90274843 | TNFSF10 | Simple_mode | 13 | 0.0184131588035138 | 0.0844694913823735 | 0.827440090964277 | 1.01858372629918 | 0.863-1.202 | 18.4939259976826 | 12 | 0.101495532764349 | -0.0062473194819354 | 0.448055854101185 | 95.5593363587366 | 39.7156780050726 | 19.6059503477637 | 0.982865559987366 |
| HFpEFmeta | GCST90274843 | TNFSF10 | Weighted_median | 13 | 0.0278275058925901 | 0.0449639979942816 | 0.535992677685855 | 1.02821830752445 | 0.941-1.123 | 18.4939259976826 | 12 | 0.101495532764349 | -0.0062473194819354 | 0.448055854101185 | 95.5593363587366 | 39.7156780050726 | 19.6059503477637 | 0.982865559987366 |
| HFpEFmeta | GCST90274843 | TNFSF10 | Weighted_mode | 13 | 0.0351792880569929 | 0.0486435679278209 | 0.469553738886488 | 1.03580539969058 | 0.942-1.139 | 18.4939259976826 | 12 | 0.101495532764349 | -0.0062473194819354 | 0.448055854101185 | 95.5593363587366 | 39.7156780050726 | 19.6059503477637 | 0.982865559987366 |
| HFpEFmeta | GCST90274844 | TNFSF11 | Egger | 16 | -0.0846757645294571 | 0.0791053976214216 | 0.284431638521097 | 0.918810146950382 | 0.787-1.073 | 12.0011060566323 | 15 | 0.678945334858898 | 0.0058037803632491 | 0.4693261026038 | 97.5713076287991 | 40.9599670375742 | 19.6500334150145 | 0.805346034763762 |
| HFpEFmeta | GCST90274844 | TNFSF11 | IVW_FE | 16 | -0.0315318231495775 | 0.0293821754694494 | 0.283198605631213 | 0.968960120600243 | 0.915-1.026 | 12.0011060566323 | 15 | 0.678945334858898 | 0.0058037803632491 | 0.4693261026038 | 97.5713076287991 | 40.9599670375742 | 19.6500334150145 | 0.805346034763762 |
| HFpEFmeta | GCST90274844 | TNFSF11 | IVW_RE | 16 | -0.0315318231495775 | 0.0293821754694494 | 0.283198605631213 | 0.968960120600243 | 0.915-1.026 | 12.0011060566323 | 15 | 0.678945334858898 | 0.0058037803632491 | 0.4693261026038 | 97.5713076287991 | 40.9599670375742 | 19.6500334150145 | 0.805346034763762 |
| HFpEFmeta | GCST90274844 | TNFSF11 | Simple_mode | 16 | -0.0443439866896799 | 0.0738279976981431 | 0.548080348008757 | 0.956624834659218 | 0.828-1.106 | 12.0011060566323 | 15 | 0.678945334858898 | 0.0058037803632491 | 0.4693261026038 | 97.5713076287991 | 40.9599670375742 | 19.6500334150145 | 0.805346034763762 |
| HFpEFmeta | GCST90274844 | TNFSF11 | Weighted_median | 16 | -0.0386353214556519 | 0.0433941083819325 | 0.373285687043577 | 0.962101502954604 | 0.884-1.048 | 12.0011060566323 | 15 | 0.678945334858898 | 0.0058037803632491 | 0.4693261026038 | 97.5713076287991 | 40.9599670375742 | 19.6500334150145 | 0.805346034763762 |
| HFpEFmeta | GCST90274844 | TNFSF11 | Weighted_mode | 16 | -0.0457112561391943 | 0.0570993861099656 | 0.423388731884979 | 0.955317764510306 | 0.854-1.068 | 12.0011060566323 | 15 | 0.678945334858898 | 0.0058037803632491 | 0.4693261026038 | 97.5713076287991 | 40.9599670375742 | 19.6500334150145 | 0.805346034763762 |
| HFpEFmeta | GCST90274846 | TNFSF12 | Egger | 19 | -0.210321001156809 | 0.118804729871723 | 0.0766757936560074 | 0.810324089247078 | 0.642-1.023 | 27.5639161555609 | 18 | 0.0690090538281172 | 0.0096717360657702 | 0.290541108135341 | 96.3190852949601 | 26.1317438692061 | 19.569376615915 | 0.463382957895263 |
| HFpEFmeta | GCST90274846 | TNFSF12 | IVW_FE | 19 | -0.0925847338823899 | 0.0334854079745049 | 0.0056935404036493 | 0.91157196666009 | 0.854-0.973 | 27.5639161555609 | 18 | 0.0690090538281172 | 0.0096717360657702 | 0.290541108135341 | 96.3190852949601 | 26.1317438692061 | 19.569376615915 | 0.463382957895263 |
| HFpEFmeta | GCST90274846 | TNFSF12 | IVW_RE | 19 | -0.0925847338823899 | 0.0414371428116516 | 0.0254606020821573 | 0.91157196666009 | 0.840-0.989 | 27.5639161555609 | 18 | 0.0690090538281172 | 0.0096717360657702 | 0.290541108135341 | 96.3190852949601 | 26.1317438692061 | 19.569376615915 | 0.463382957895263 |
| HFpEFmeta | GCST90274846 | TNFSF12 | Simple_mode | 19 | -0.0683457539243099 | 0.0901260157499668 | 0.448250182097255 | 0.933937505189158 | 0.783-1.114 | 27.5639161555609 | 18 | 0.0690090538281172 | 0.0096717360657702 | 0.290541108135341 | 96.3190852949601 | 26.1317438692061 | 19.569376615915 | 0.463382957895263 |
| HFpEFmeta | GCST90274846 | TNFSF12 | Weighted_median | 19 | -0.0738268977762916 | 0.0510951586059921 | 0.148488708337202 | 0.928832462890925 | 0.840-1.027 | 27.5639161555609 | 18 | 0.0690090538281172 | 0.0096717360657702 | 0.290541108135341 | 96.3190852949601 | 26.1317438692061 | 19.569376615915 | 0.463382957895263 |
| HFpEFmeta | GCST90274846 | TNFSF12 | Weighted_mode | 19 | -0.0461213455464803 | 0.0866311862083258 | 0.594457761566494 | 0.95492607913299 | 0.806-1.132 | 27.5639161555609 | 18 | 0.0690090538281172 | 0.0096717360657702 | 0.290541108135341 | 96.3190852949601 | 26.1317438692061 | 19.569376615915 | 0.463382957895263 |
| HFpEFmeta | GCST90274842 | TNFSF14 | Egger | 12 | -0.014824360915528 | 0.0414977202172526 | 0.720917278000144 | 0.985284978958029 | 0.908-1.069 | 6.66224571851672 | 11 | 0.825739015188998 | 0.0071927541536693 | 0.236189055223695 | 97.4551625307807 | 46.8295750591978 | 20.0490086879038 | 0.919255199544055 |
| HFpEFmeta | GCST90274842 | TNFSF14 | IVW_FE | 12 | 0.0221109985177657 | 0.0273831585437347 | 0.419397445054899 | 1.02235725831291 | 0.969-1.079 | 6.66224571851672 | 11 | 0.825739015188998 | 0.0071927541536693 | 0.236189055223695 | 97.4551625307807 | 46.8295750591978 | 20.0490086879038 | 0.919255199544055 |
| HFpEFmeta | GCST90274842 | TNFSF14 | IVW_RE | 12 | 0.0221109985177657 | 0.0273831585437347 | 0.419397445054899 | 1.02235725831291 | 0.969-1.079 | 6.66224571851672 | 11 | 0.825739015188998 | 0.0071927541536693 | 0.236189055223695 | 97.4551625307807 | 46.8295750591978 | 20.0490086879038 | 0.919255199544055 |
| HFpEFmeta | GCST90274842 | TNFSF14 | Simple_mode | 12 | 0.0254871175887828 | 0.0676794709581498 | 0.706481553336688 | 1.02581469121864 | 0.898-1.171 | 6.66224571851672 | 11 | 0.825739015188998 | 0.0071927541536693 | 0.236189055223695 | 97.4551625307807 | 46.8295750591978 | 20.0490086879038 | 0.919255199544055 |
| HFpEFmeta | GCST90274842 | TNFSF14 | Weighted_median | 12 | -0.0008813149480773 | 0.035298517750014 | 0.980080904704463 | 0.999119073295878 | 0.932-1.071 | 6.66224571851672 | 11 | 0.825739015188998 | 0.0071927541536693 | 0.236189055223695 | 97.4551625307807 | 46.8295750591978 | 20.0490086879038 | 0.919255199544055 |
| HFpEFmeta | GCST90274842 | TNFSF14 | Weighted_mode | 12 | 0.0039681767809243 | 0.0377405888263696 | 0.916261959816959 | 1.00397606041885 | 0.932-1.081 | 6.66224571851672 | 11 | 0.825739015188998 | 0.0071927541536693 | 0.236189055223695 | 97.4551625307807 | 46.8295750591978 | 20.0490086879038 | 0.919255199544055 |
| HFpEFmeta | GCST90274845 | TSLP | Egger | 9 | 0.0913921374469276 | 0.158341814909252 | 0.563816122687779 | 1.09569858547163 | 0.803-1.494 | 6.5021737722698 | 8 | 0.591166538145501 | -0.0042352101801662 | 0.768154434831658 | 95.4654701259496 | 21.3295769216708 | 19.6714585166399 | 0.883642985875133 |
| HFpEFmeta | GCST90274845 | TSLP | IVW_FE | 9 | 0.0469289392251678 | 0.0481912064092707 | 0.330152324392907 | 1.04804753136383 | 0.954-1.152 | 6.5021737722698 | 8 | 0.591166538145501 | -0.0042352101801662 | 0.768154434831658 | 95.4654701259496 | 21.3295769216708 | 19.6714585166399 | 0.883642985875133 |
| HFpEFmeta | GCST90274845 | TSLP | IVW_RE | 9 | 0.0469289392251678 | 0.0481912064092707 | 0.330152324392907 | 1.04804753136383 | 0.954-1.152 | 6.5021737722698 | 8 | 0.591166538145501 | -0.0042352101801662 | 0.768154434831658 | 95.4654701259496 | 21.3295769216708 | 19.6714585166399 | 0.883642985875133 |
| HFpEFmeta | GCST90274845 | TSLP | Simple_mode | 9 | -0.0301416371265287 | 0.10696177098622 | 0.778098232620854 | 0.970308092165315 | 0.787-1.197 | 6.5021737722698 | 8 | 0.591166538145501 | -0.0042352101801662 | 0.768154434831658 | 95.4654701259496 | 21.3295769216708 | 19.6714585166399 | 0.883642985875133 |
| HFpEFmeta | GCST90274845 | TSLP | Weighted_median | 9 | 0.0254518420568567 | 0.0652628753905226 | 0.696544244208524 | 1.02577850569798 | 0.903-1.166 | 6.5021737722698 | 8 | 0.591166538145501 | -0.0042352101801662 | 0.768154434831658 | 95.4654701259496 | 21.3295769216708 | 19.6714585166399 | 0.883642985875133 |
| HFpEFmeta | GCST90274845 | TSLP | Weighted_mode | 9 | -0.0269933719936902 | 0.102487508230058 | 0.792256109491119 | 0.973367692990167 | 0.796-1.190 | 6.5021737722698 | 8 | 0.591166538145501 | -0.0042352101801662 | 0.768154434831658 | 95.4654701259496 | 21.3295769216708 | 19.6714585166399 | 0.883642985875133 |
| HFpEFmeta | GCST90274848 | VEGFA | Egger | 16 | 0.0524185300130713 | 0.100401481321004 | 0.601608219117665 | 1.05381670414805 | 0.866-1.283 | 10.853621971779 | 15 | 0.762900152326158 | -0.0001965247289885 | 0.982892535261431 | 96.3681676777278 | 25.8485656740253 | 19.634066587396 | 0.793500586116138 |
| HFpEFmeta | GCST90274848 | VEGFA | IVW_FE | 16 | 0.0504125144299987 | 0.0364470281173333 | 0.166612085423053 | 1.05170485033185 | 0.979-1.130 | 10.853621971779 | 15 | 0.762900152326158 | -0.0001965247289885 | 0.982892535261431 | 96.3681676777278 | 25.8485656740253 | 19.634066587396 | 0.793500586116138 |
| HFpEFmeta | GCST90274848 | VEGFA | IVW_RE | 16 | 0.0504125144299987 | 0.0364470281173333 | 0.166612085423053 | 1.05170485033185 | 0.979-1.130 | 10.853621971779 | 15 | 0.762900152326158 | -0.0001965247289885 | 0.982892535261431 | 96.3681676777278 | 25.8485656740253 | 19.634066587396 | 0.793500586116138 |
| HFpEFmeta | GCST90274848 | VEGFA | Simple_mode | 16 | 0.0208805960642693 | 0.0878178997157971 | 0.812058303997741 | 1.02110012098495 | 0.860-1.213 | 10.853621971779 | 15 | 0.762900152326158 | -0.0001965247289885 | 0.982892535261431 | 96.3681676777278 | 25.8485656740253 | 19.634066587396 | 0.793500586116138 |
| HFpEFmeta | GCST90274848 | VEGFA | Weighted_median | 16 | 0.0351497702383679 | 0.0503627527112773 | 0.485219801574522 | 1.03577482542591 | 0.938-1.143 | 10.853621971779 | 15 | 0.762900152326158 | -0.0001965247289885 | 0.982892535261431 | 96.3681676777278 | 25.8485656740253 | 19.634066587396 | 0.793500586116138 |
| HFpEFmeta | GCST90274848 | VEGFA | Weighted_mode | 16 | 0.0351948794989952 | 0.072216326987787 | 0.626007842427815 | 1.03582154951629 | 0.899-1.193 | 10.853621971779 | 15 | 0.762900152326158 | -0.0001965247289885 | 0.982892535261431 | 96.3681676777278 | 25.8485656740253 | 19.634066587396 | 0.793500586116138 |

| outcome | gcst | gene | method | n_iv | beta | se | p | OR | OR_95CI | Q | Q_df | Q_p | egger_intercept | egger_intercept_p | I2_GX | mean_F | min_F | FDR |
|---|---|---|---|---|---|---|---|---|---|---|---|---|---|---|---|---|---|---|
| HFpEF_BBJ | GCST90274759 | ADA | Egger | 10 | -0.0726340580025209 | 0.19660266597577 | 0.711795356146031 | 0.929941072261055 | 0.633-1.367 | 9.32364653910776 | 9 | 0.407951006225903 | 0.0065744714088104 | 0.734618921403165 | 97.6219324266912 | 38.4129519183604 | 19.8512971476825 | 0.98569947061312 |
| HFpEF_BBJ | GCST90274759 | ADA | IVW_FE | 10 | -0.0119860553105379 | 0.0760446147998575 | 0.874757246744972 | 0.9880854913112 | 0.851-1.147 | 9.32364653910776 | 9 | 0.407951006225903 | 0.0065744714088104 | 0.734618921403165 | 97.6219324266912 | 38.4129519183604 | 19.8512971476825 | 0.98569947061312 |
| HFpEF_BBJ | GCST90274759 | ADA | IVW_RE | 10 | -0.0119860553105379 | 0.0773998484116467 | 0.876932556498443 | 0.9880854913112 | 0.849-1.150 | 9.32364653910776 | 9 | 0.407951006225903 | 0.0065744714088104 | 0.734618921403165 | 97.6219324266912 | 38.4129519183604 | 19.8512971476825 | 0.98569947061312 |
| HFpEF_BBJ | GCST90274759 | ADA | Simple_mode | 10 | -0.19472741257843 | 0.169393906794697 | 0.250327687862839 | 0.823058983006528 | 0.591-1.147 | 9.32364653910776 | 9 | 0.407951006225903 | 0.0065744714088104 | 0.734618921403165 | 97.6219324266912 | 38.4129519183604 | 19.8512971476825 | 0.98569947061312 |
| HFpEF_BBJ | GCST90274759 | ADA | Weighted_median | 10 | -0.0421579511412904 | 0.101953303156277 | 0.679238452339105 | 0.958718337956876 | 0.785-1.171 | 9.32364653910776 | 9 | 0.407951006225903 | 0.0065744714088104 | 0.734618921403165 | 97.6219324266912 | 38.4129519183604 | 19.8512971476825 | 0.98569947061312 |
| HFpEF_BBJ | GCST90274759 | ADA | Weighted_mode | 10 | -0.0651605778513064 | 0.10741197179168 | 0.544088740606577 | 0.936917003178216 | 0.759-1.156 | 9.32364653910776 | 9 | 0.407951006225903 | 0.0065744714088104 | 0.734618921403165 | 97.6219324266912 | 38.4129519183604 | 19.8512971476825 | 0.98569947061312 |
| HFpEF_BBJ | GCST90274760 | ARTN | Egger | 18 | 0.110615359842699 | 0.146715306433461 | 0.450881887333933 | 1.11696519454932 | 0.838-1.489 | 17.6751418173144 | 17 | 0.409606760101555 | -0.002997163103822 | 0.825922657236981 | 95.6352831571942 | 21.6794085388804 | 19.6304113916806 | 0.811351418389572 |
| HFpEF_BBJ | GCST90274760 | ARTN | IVW_FE | 18 | 0.0814522072622577 | 0.0598317587820319 | 0.173401829096922 | 1.08486136785015 | 0.965-1.220 | 17.6751418173144 | 17 | 0.409606760101555 | -0.002997163103822 | 0.825922657236981 | 95.6352831571942 | 21.6794085388804 | 19.6304113916806 | 0.811351418389572 |
| HFpEF_BBJ | GCST90274760 | ARTN | IVW_RE | 18 | 0.0814522072622577 | 0.0610082773326545 | 0.181843318046467 | 1.08486136785015 | 0.963-1.223 | 17.6751418173144 | 17 | 0.409606760101555 | -0.002997163103822 | 0.825922657236981 | 95.6352831571942 | 21.6794085388804 | 19.6304113916806 | 0.811351418389572 |
| HFpEF_BBJ | GCST90274760 | ARTN | Simple_mode | 18 | 0.169592377892122 | 0.14817102019422 | 0.25238656101487 | 1.18482179331764 | 0.886-1.584 | 17.6751418173144 | 17 | 0.409606760101555 | -0.002997163103822 | 0.825922657236981 | 95.6352831571942 | 21.6794085388804 | 19.6304113916806 | 0.811351418389572 |
| HFpEF_BBJ | GCST90274760 | ARTN | Weighted_median | 18 | 0.123190678999679 | 0.087864574482764 | 0.160899798639438 | 1.13110007741755 | 0.952-1.344 | 17.6751418173144 | 17 | 0.409606760101555 | -0.002997163103822 | 0.825922657236981 | 95.6352831571942 | 21.6794085388804 | 19.6304113916806 | 0.811351418389572 |
| HFpEF_BBJ | GCST90274760 | ARTN | Weighted_mode | 18 | 0.195493855846931 | 0.125300408066991 | 0.118712325525585 | 1.21591132315393 | 0.951-1.554 | 17.6751418173144 | 17 | 0.409606760101555 | -0.002997163103822 | 0.825922657236981 | 95.6352831571942 | 21.6794085388804 | 19.6304113916806 | 0.811351418389572 |
| HFpEF_BBJ | GCST90274761 | AXIN1 | Egger | 7 | 0.632611359953992 | 0.546343331928031 | 0.246904536839341 | 1.88252010381821 | 0.645-5.493 | 14.2339188628444 | 6 | 0.0271295583748839 | -0.0429030533622506 | 0.335088765021252 | 96.1100481991766 | 22.1204125470497 | 19.5613260663934 | 0.924850401657192 |
| HFpEF_BBJ | GCST90274761 | AXIN1 | IVW_FE | 7 | 0.124772801371525 | 0.0933497876368067 | 0.181348077914001 | 1.13289103253633 | 0.943-1.360 | 14.2339188628444 | 6 | 0.0271295583748839 | -0.0429030533622506 | 0.335088765021252 | 96.1100481991766 | 22.1204125470497 | 19.5613260663934 | 0.924850401657192 |
| HFpEF_BBJ | GCST90274761 | AXIN1 | IVW_RE | 7 | 0.124772801371525 | 0.143780487589611 | 0.385503471161378 | 1.13289103253633 | 0.855-1.502 | 14.2339188628444 | 6 | 0.0271295583748839 | -0.0429030533622506 | 0.335088765021252 | 96.1100481991766 | 22.1204125470497 | 19.5613260663934 | 0.924850401657192 |
| HFpEF_BBJ | GCST90274761 | AXIN1 | Simple_mode | 7 | 0.040012295220841 | 0.282942344312662 | 0.887542095014425 | 1.04082357126938 | 0.598-1.812 | 14.2339188628444 | 6 | 0.0271295583748839 | -0.0429030533622506 | 0.335088765021252 | 96.1100481991766 | 22.1204125470497 | 19.5613260663934 | 0.924850401657192 |
| HFpEF_BBJ | GCST90274761 | AXIN1 | Weighted_median | 7 | 0.23453342478033 | 0.135016768450667 | 0.0823750161450569 | 1.26431873130538 | 0.970-1.647 | 14.2339188628444 | 6 | 0.0271295583748839 | -0.0429030533622506 | 0.335088765021252 | 96.1100481991766 | 22.1204125470497 | 19.5613260663934 | 0.924850401657192 |
| HFpEF_BBJ | GCST90274761 | AXIN1 | Weighted_mode | 7 | 0.21477827406504 | 0.143198603711981 | 0.133649918058606 | 1.23958701790277 | 0.936-1.641 | 14.2339188628444 | 6 | 0.0271295583748839 | -0.0429030533622506 | 0.335088765021252 | 96.1100481991766 | 22.1204125470497 | 19.5613260663934 | 0.924850401657192 |
| HFpEF_BBJ | GCST90274763 | CASP8 | Egger | 13 | -0.415911745907022 | 0.479283023900995 | 0.385515325278618 | 0.659738492537445 | 0.258-1.688 | 14.898753069373 | 12 | 0.247020138598439 | 0.034674405327332 | 0.340642623493932 | 95.2907516902165 | 21.5607606287223 | 19.6864093823553 | 0.970178245717634 |
| HFpEF_BBJ | GCST90274763 | CASP8 | IVW_FE | 13 | 0.0326208074526081 | 0.0807068302707226 | 0.686073792759425 | 1.03315869887564 | 0.882-1.210 | 14.898753069373 | 12 | 0.247020138598439 | 0.034674405327332 | 0.340642623493932 | 95.2907516902165 | 21.5607606287223 | 19.6864093823553 | 0.970178245717634 |
| HFpEF_BBJ | GCST90274763 | CASP8 | IVW_RE | 13 | 0.0326208074526081 | 0.0899279366780484 | 0.716796227707065 | 1.03315869887564 | 0.866-1.232 | 14.898753069373 | 12 | 0.247020138598439 | 0.034674405327332 | 0.340642623493932 | 95.2907516902165 | 21.5607606287223 | 19.6864093823553 | 0.970178245717634 |
| HFpEF_BBJ | GCST90274763 | CASP8 | Simple_mode | 13 | 0.0064651862989251 | 0.171762942215831 | 0.969974579785385 | 1.00648613072808 | 0.719-1.409 | 14.898753069373 | 12 | 0.247020138598439 | 0.034674405327332 | 0.340642623493932 | 95.2907516902165 | 21.5607606287223 | 19.6864093823553 | 0.970178245717634 |
| HFpEF_BBJ | GCST90274763 | CASP8 | Weighted_median | 13 | 0.0442622213944112 | 0.113064177361779 | 0.695443402288987 | 1.04525640754834 | 0.837-1.305 | 14.898753069373 | 12 | 0.247020138598439 | 0.034674405327332 | 0.340642623493932 | 95.2907516902165 | 21.5607606287223 | 19.6864093823553 | 0.970178245717634 |
| HFpEF_BBJ | GCST90274763 | CASP8 | Weighted_mode | 13 | -0.036432174094653 | 0.150513426227281 | 0.808739364988178 | 0.964223491009724 | 0.718-1.295 | 14.898753069373 | 12 | 0.247020138598439 | 0.034674405327332 | 0.340642623493932 | 95.2907516902165 | 21.5607606287223 | 19.6864093823553 | 0.970178245717634 |
| HFpEF_BBJ | GCST90274764 | CCL11 | Egger | 16 | -0.198716856340532 | 0.18751409152622 | 0.289261266616245 | 0.819781976543735 | 0.568-1.184 | 19.3228629886555 | 15 | 0.199474342365637 | 0.0170909179297105 | 0.343603577391698 | 96.6077546630204 | 27.6545293114028 | 19.642624 | 0.924850401657192 |
| HFpEF_BBJ | GCST90274764 | CCL11 | IVW_FE | 16 | -0.0347160946622949 | 0.0631628609293585 | 0.582574357273737 | 0.965879595708022 | 0.853-1.093 | 19.3228629886555 | 15 | 0.199474342365637 | 0.0170909179297105 | 0.343603577391698 | 96.6077546630204 | 27.6545293114028 | 19.642624 | 0.924850401657192 |
| HFpEF_BBJ | GCST90274764 | CCL11 | IVW_RE | 16 | -0.0347160946622949 | 0.0716888973658181 | 0.628201070647064 | 0.965879595708022 | 0.839-1.112 | 19.3228629886555 | 15 | 0.199474342365637 | 0.0170909179297105 | 0.343603577391698 | 96.6077546630204 | 27.6545293114028 | 19.642624 | 0.924850401657192 |
| HFpEF_BBJ | GCST90274764 | CCL11 | Simple_mode | 16 | 0.0479041557917988 | 0.1912359678417 | 0.802202541010579 | 1.04907010321249 | 0.721-1.526 | 19.3228629886555 | 15 | 0.199474342365637 | 0.0170909179297105 | 0.343603577391698 | 96.6077546630204 | 27.6545293114028 | 19.642624 | 0.924850401657192 |
| HFpEF_BBJ | GCST90274764 | CCL11 | Weighted_median | 16 | -0.118529767163739 | 0.0930676355345173 | 0.202809683054428 | 0.888225375313096 | 0.740-1.066 | 19.3228629886555 | 15 | 0.199474342365637 | 0.0170909179297105 | 0.343603577391698 | 96.6077546630204 | 27.6545293114028 | 19.642624 | 0.924850401657192 |
| HFpEF_BBJ | GCST90274764 | CCL11 | Weighted_mode | 16 | -0.189873108716218 | 0.112878119474088 | 0.0925480351920237 | 0.827064074507384 | 0.663-1.032 | 19.3228629886555 | 15 | 0.199474342365637 | 0.0170909179297105 | 0.343603577391698 | 96.6077546630204 | 27.6545293114028 | 19.642624 | 0.924850401657192 |
| HFpEF_BBJ | GCST90274824 | CCL13 | Egger | 19 | -0.0734830525256121 | 0.0791939523312132 | 0.353466098896533 | 0.929151892435985 | 0.796-1.085 | 11.1942012380008 | 18 | 0.885934548810368 | 0.004529310662197 | 0.670427549460766 | 98.1891547192661 | 62.2869965067736 | 19.5354232166295 | 0.924850401657192 |
| HFpEF_BBJ | GCST90274824 | CCL13 | IVW_FE | 19 | -0.0454271499768067 | 0.0438786573911728 | 0.300533341405975 | 0.955589214732756 | 0.877-1.041 | 11.1942012380008 | 18 | 0.885934548810368 | 0.004529310662197 | 0.670427549460766 | 98.1891547192661 | 62.2869965067736 | 19.5354232166295 | 0.924850401657192 |
| HFpEF_BBJ | GCST90274824 | CCL13 | IVW_RE | 19 | -0.0454271499768067 | 0.0438786573911728 | 0.300533341405975 | 0.955589214732756 | 0.877-1.041 | 11.1942012380008 | 18 | 0.885934548810368 | 0.004529310662197 | 0.670427549460766 | 98.1891547192661 | 62.2869965067736 | 19.5354232166295 | 0.924850401657192 |
| HFpEF_BBJ | GCST90274824 | CCL13 | Simple_mode | 19 | -0.0683911605531005 | 0.0823874848442488 | 0.406473262187204 | 0.93389509919831 | 0.795-1.098 | 11.1942012380008 | 18 | 0.885934548810368 | 0.004529310662197 | 0.670427549460766 | 98.1891547192661 | 62.2869965067736 | 19.5354232166295 | 0.924850401657192 |
| HFpEF_BBJ | GCST90274824 | CCL13 | Weighted_median | 19 | -0.0601735036363582 | 0.059113058865655 | 0.308706820610851 | 0.941601148187469 | 0.839-1.057 | 11.1942012380008 | 18 | 0.885934548810368 | 0.004529310662197 | 0.670427549460766 | 98.1891547192661 | 62.2869965067736 | 19.5354232166295 | 0.924850401657192 |
| HFpEF_BBJ | GCST90274824 | CCL13 | Weighted_mode | 19 | -0.0597884570325929 | 0.0571658499547913 | 0.295617748847334 | 0.941963778321951 | 0.842-1.054 | 11.1942012380008 | 18 | 0.885934548810368 | 0.004529310662197 | 0.670427549460766 | 98.1891547192661 | 62.2869965067736 | 19.5354232166295 | 0.924850401657192 |
| HFpEF_BBJ | GCST90274765 | CCL19 | Egger | 18 | 0.0505595093958503 | 0.0700638101621553 | 0.470527588983948 | 1.05185945701334 | 0.917-1.207 | 24.3587313703499 | 17 | 0.110011115003157 | -0.0077050991744181 | 0.412321871225208 | 98.0411403982722 | 48.5282461050566 | 19.7910913872452 | 0.98569947061312 |
| HFpEF_BBJ | GCST90274765 | CCL19 | IVW_FE | 18 | 0.0089260373734618 | 0.0399335926162762 | 0.823129245456865 | 1.00896599323909 | 0.933-1.091 | 24.3587313703499 | 17 | 0.110011115003157 | -0.0077050991744181 | 0.412321871225208 | 98.0411403982722 | 48.5282461050566 | 19.7910913872452 | 0.98569947061312 |
| HFpEF_BBJ | GCST90274765 | CCL19 | IVW_RE | 18 | 0.0089260373734618 | 0.047801470346219 | 0.851871204396687 | 1.00896599323909 | 0.919-1.108 | 24.3587313703499 | 17 | 0.110011115003157 | -0.0077050991744181 | 0.412321871225208 | 98.0411403982722 | 48.5282461050566 | 19.7910913872452 | 0.98569947061312 |
| HFpEF_BBJ | GCST90274765 | CCL19 | Simple_mode | 18 | -0.0546446026671933 | 0.127785425226617 | 0.668922109066071 | 0.946821586031664 | 0.737-1.216 | 24.3587313703499 | 17 | 0.110011115003157 | -0.0077050991744181 | 0.412321871225208 | 98.0411403982722 | 48.5282461050566 | 19.7910913872452 | 0.98569947061312 |
| HFpEF_BBJ | GCST90274765 | CCL19 | Weighted_median | 18 | 0.0303012073275307 | 0.0472597273556955 | 0.521416528211737 | 1.03076496115896 | 0.940-1.131 | 24.3587313703499 | 17 | 0.110011115003157 | -0.0077050991744181 | 0.412321871225208 | 98.0411403982722 | 48.5282461050566 | 19.7910913872452 | 0.98569947061312 |
| HFpEF_BBJ | GCST90274765 | CCL19 | Weighted_mode | 18 | 0.0253713830007692 | 0.0480865742069512 | 0.59776390685498 | 1.02569597584784 | 0.933-1.127 | 24.3587313703499 | 17 | 0.110011115003157 | -0.0077050991744181 | 0.412321871225208 | 98.0411403982722 | 48.5282461050566 | 19.7910913872452 | 0.98569947061312 |
| HFpEF_BBJ | GCST90274821 | CCL2 | Egger | 18 | -0.100705219924427 | 0.0760692847870878 | 0.185548948524924 | 0.904199533611233 | 0.779-1.050 | 16.0883513339183 | 17 | 0.51758043173207 | 0.0057819444763038 | 0.535669002594939 | 97.0756918362982 | 47.1745311374018 | 19.598030551698 | 0.811351418389572 |
| HFpEF_BBJ | GCST90274821 | CCL2 | IVW_FE | 18 | -0.0622642894340559 | 0.0439840240759103 | 0.156889288181103 | 0.939634518496864 | 0.862-1.024 | 16.0883513339183 | 17 | 0.51758043173207 | 0.0057819444763038 | 0.535669002594939 | 97.0756918362982 | 47.1745311374018 | 19.598030551698 | 0.811351418389572 |
| HFpEF_BBJ | GCST90274821 | CCL2 | IVW_RE | 18 | -0.0622642894340559 | 0.0439840240759103 | 0.156889288181103 | 0.939634518496864 | 0.862-1.024 | 16.0883513339183 | 17 | 0.51758043173207 | 0.0057819444763038 | 0.535669002594939 | 97.0756918362982 | 47.1745311374018 | 19.598030551698 | 0.811351418389572 |
| HFpEF_BBJ | GCST90274821 | CCL2 | Simple_mode | 18 | 0.0216199352957752 | 0.109586963000005 | 0.843604007816561 | 1.02185533951063 | 0.824-1.267 | 16.0883513339183 | 17 | 0.51758043173207 | 0.0057819444763038 | 0.535669002594939 | 97.0756918362982 | 47.1745311374018 | 19.598030551698 | 0.811351418389572 |
| HFpEF_BBJ | GCST90274821 | CCL2 | Weighted_median | 18 | -0.0959591966367818 | 0.0592702220777989 | 0.105444696280245 | 0.908501085212192 | 0.809-1.020 | 16.0883513339183 | 17 | 0.51758043173207 | 0.0057819444763038 | 0.535669002594939 | 97.0756918362982 | 47.1745311374018 | 19.598030551698 | 0.811351418389572 |
| HFpEF_BBJ | GCST90274821 | CCL2 | Weighted_mode | 18 | -0.079869758806889 | 0.0570522023108152 | 0.16153076839936 | 0.923236581990614 | 0.826-1.032 | 16.0883513339183 | 17 | 0.51758043173207 | 0.0057819444763038 | 0.535669002594939 | 97.0756918362982 | 47.1745311374018 | 19.598030551698 | 0.811351418389572 |
| HFpEF_BBJ | GCST90274766 | CCL20 | Egger | 20 | -0.114323759325424 | 0.273382665293548 | 0.675813922603704 | 0.891969125806746 | 0.522-1.524 | 25.888510599361 | 19 | 0.13332566656618 | 0.0136873118777125 | 0.537770240098826 | 95.9721048128075 | 25.2511629307175 | 19.673517169615 | 0.924850401657192 |
| HFpEF_BBJ | GCST90274766 | CCL20 | IVW_FE | 20 | 0.0471411657547429 | 0.0656679903784159 | 0.472836644174427 | 1.04826997845799 | 0.922-1.192 | 25.888510599361 | 19 | 0.13332566656618 | 0.0136873118777125 | 0.537770240098826 | 95.9721048128075 | 25.2511629307175 | 19.673517169615 | 0.924850401657192 |
| HFpEF_BBJ | GCST90274766 | CCL20 | IVW_RE | 20 | 0.0471411657547429 | 0.0766532297198576 | 0.538559635761771 | 1.04826997845799 | 0.902-1.218 | 25.888510599361 | 19 | 0.13332566656618 | 0.0136873118777125 | 0.537770240098826 | 95.9721048128075 | 25.2511629307175 | 19.673517169615 | 0.924850401657192 |
| HFpEF_BBJ | GCST90274766 | CCL20 | Simple_mode | 20 | 0.178309551292461 | 0.16258118638065 | 0.272754363572259 | 1.19519523820844 | 0.869-1.644 | 25.888510599361 | 19 | 0.13332566656618 | 0.0136873118777125 | 0.537770240098826 | 95.9721048128075 | 25.2511629307175 | 19.673517169615 | 0.924850401657192 |
| HFpEF_BBJ | GCST90274766 | CCL20 | Weighted_median | 20 | 0.160304018228505 | 0.0936504560378638 | 0.0869469824437369 | 1.17386769392553 | 0.977-1.410 | 25.888510599361 | 19 | 0.13332566656618 | 0.0136873118777125 | 0.537770240098826 | 95.9721048128075 | 25.2511629307175 | 19.673517169615 | 0.924850401657192 |
| HFpEF_BBJ | GCST90274766 | CCL20 | Weighted_mode | 20 | 0.164016353229869 | 0.131212264602399 | 0.211296700746827 | 1.1782335828598 | 0.911-1.524 | 25.888510599361 | 19 | 0.13332566656618 | 0.0136873118777125 | 0.537770240098826 | 95.9721048128075 | 25.2511629307175 | 19.673517169615 | 0.924850401657192 |
| HFpEF_BBJ | GCST90274767 | CCL23 | Egger | 16 | -0.0155782766328884 | 0.0407881697224186 | 0.702512360351592 | 0.984542437068485 | 0.909-1.066 | 8.03017617873712 | 15 | 0.922567200207493 | -0.0013747002508507 | 0.858332880782134 | 98.9564502119246 | 89.8428158547095 | 19.7771828937802 | 0.924850401657192 |
| HFpEF_BBJ | GCST90274767 | CCL23 | IVW_FE | 16 | -0.0206227043397781 | 0.0294110934018109 | 0.483185727814189 | 0.979588489340861 | 0.925-1.038 | 8.03017617873712 | 15 | 0.922567200207493 | -0.0013747002508507 | 0.858332880782134 | 98.9564502119246 | 89.8428158547095 | 19.7771828937802 | 0.924850401657192 |
| HFpEF_BBJ | GCST90274767 | CCL23 | IVW_RE | 16 | -0.0206227043397781 | 0.0294110934018109 | 0.483185727814189 | 0.979588489340861 | 0.925-1.038 | 8.03017617873712 | 15 | 0.922567200207493 | -0.0013747002508507 | 0.858332880782134 | 98.9564502119246 | 89.8428158547095 | 19.7771828937802 | 0.924850401657192 |
| HFpEF_BBJ | GCST90274767 | CCL23 | Simple_mode | 16 | 0.0555318827100876 | 0.0896127602877395 | 0.535463728202155 | 1.0571027198347 | 0.887-1.260 | 8.03017617873712 | 15 | 0.922567200207493 | -0.0013747002508507 | 0.858332880782134 | 98.9564502119246 | 89.8428158547095 | 19.7771828937802 | 0.924850401657192 |
| HFpEF_BBJ | GCST90274767 | CCL23 | Weighted_median | 16 | -0.0176570321684655 | 0.0334902471037392 | 0.598034516793591 | 0.982497939768686 | 0.920-1.049 | 8.03017617873712 | 15 | 0.922567200207493 | -0.0013747002508507 | 0.858332880782134 | 98.9564502119246 | 89.8428158547095 | 19.7771828937802 | 0.924850401657192 |
| HFpEF_BBJ | GCST90274767 | CCL23 | Weighted_mode | 16 | -0.0174905043285883 | 0.0345452244176724 | 0.612640837023863 | 0.982661566652117 | 0.918-1.052 | 8.03017617873712 | 15 | 0.922567200207493 | -0.0013747002508507 | 0.858332880782134 | 98.9564502119246 | 89.8428158547095 | 19.7771828937802 | 0.924850401657192 |
| HFpEF_BBJ | GCST90274768 | CCL25 | Egger | 21 | 0.013419218948929 | 0.0348374443816016 | 0.700092744206126 | 1.01350966076758 | 0.947-1.085 | 21.1062691054397 | 20 | 0.390901541642026 | -0.0039113700708512 | 0.545066421235779 | 99.4258646133571 | 166.457852880062 | 19.6788964893437 | 0.988573538303378 |
| HFpEF_BBJ | GCST90274768 | CCL25 | IVW_FE | 21 | -0.0003713517448137 | 0.0252410942653488 | 0.988261795140551 | 0.999628717197711 | 0.951-1.050 | 21.1062691054397 | 20 | 0.390901541642026 | -0.0039113700708512 | 0.545066421235779 | 99.4258646133571 | 166.457852880062 | 19.6788964893437 | 0.988573538303378 |
| HFpEF_BBJ | GCST90274768 | CCL25 | IVW_RE | 21 | -0.0003713517448137 | 0.025929785041046 | 0.988573538303378 | 0.999628717197711 | 0.950-1.052 | 21.1062691054397 | 20 | 0.390901541642026 | -0.0039113700708512 | 0.545066421235779 | 99.4258646133571 | 166.457852880062 | 19.6788964893437 | 0.988573538303378 |
| HFpEF_BBJ | GCST90274768 | CCL25 | Simple_mode | 21 | -0.0107654703696498 | 0.0886089217658672 | 0.903299605661517 | 0.989292269920279 | 0.832-1.177 | 21.1062691054397 | 20 | 0.390901541642026 | -0.0039113700708512 | 0.545066421235779 | 99.4258646133571 | 166.457852880062 | 19.6788964893437 | 0.988573538303378 |
| HFpEF_BBJ | GCST90274768 | CCL25 | Weighted_median | 21 | 0.0304853118863631 | 0.0305640978452492 | 0.318559585548797 | 1.03095474715709 | 0.971-1.095 | 21.1062691054397 | 20 | 0.390901541642026 | -0.0039113700708512 | 0.545066421235779 | 99.4258646133571 | 166.457852880062 | 19.6788964893437 | 0.988573538303378 |
| HFpEF_BBJ | GCST90274768 | CCL25 | Weighted_mode | 21 | 0.0284020939147013 | 0.0312581002165889 | 0.363544682970742 | 1.02880927921444 | 0.968-1.094 | 21.1062691054397 | 20 | 0.390901541642026 | -0.0039113700708512 | 0.545066421235779 | 99.4258646133571 | 166.457852880062 | 19.6788964893437 | 0.988573538303378 |
| HFpEF_BBJ | GCST90274769 | CCL28 | Egger | 11 | 0.197881126642325 | 0.365011461412706 | 0.587733740964178 | 1.21881750028117 | 0.596-2.493 | 6.42428795741792 | 10 | 0.778446490449594 | -0.0148168637195771 | 0.551778338514522 | 95.6313102226846 | 23.2582306154573 | 20.0138504155125 | 0.98569947061312 |
| HFpEF_BBJ | GCST90274769 | CCL28 | IVW_FE | 11 | -0.0117698895673962 | 0.0954998588566643 | 0.901913013857229 | 0.988299104632827 | 0.820-1.192 | 6.42428795741792 | 10 | 0.778446490449594 | -0.0148168637195771 | 0.551778338514522 | 95.6313102226846 | 23.2582306154573 | 20.0138504155125 | 0.98569947061312 |
| HFpEF_BBJ | GCST90274769 | CCL28 | IVW_RE | 11 | -0.0117698895673962 | 0.0954998588566643 | 0.901913013857229 | 0.988299104632827 | 0.820-1.192 | 6.42428795741792 | 10 | 0.778446490449594 | -0.0148168637195771 | 0.551778338514522 | 95.6313102226846 | 23.2582306154573 | 20.0138504155125 | 0.98569947061312 |
| HFpEF_BBJ | GCST90274769 | CCL28 | Simple_mode | 11 | -0.145210824674327 | 0.192359532019573 | 0.450313309525432 | 0.864839944290002 | 0.593-1.261 | 6.42428795741792 | 10 | 0.778446490449594 | -0.0148168637195771 | 0.551778338514522 | 95.6313102226846 | 23.2582306154573 | 20.0138504155125 | 0.98569947061312 |
| HFpEF_BBJ | GCST90274769 | CCL28 | Weighted_median | 11 | -0.112333325000787 | 0.126655309924542 | 0.375121133358472 | 0.893746299858647 | 0.697-1.146 | 6.42428795741792 | 10 | 0.778446490449594 | -0.0148168637195771 | 0.551778338514522 | 95.6313102226846 | 23.2582306154573 | 20.0138504155125 | 0.98569947061312 |
| HFpEF_BBJ | GCST90274769 | CCL28 | Weighted_mode | 11 | -0.166136010918376 | 0.184079521083508 | 0.366779082329141 | 0.846931034487567 | 0.590-1.215 | 6.42428795741792 | 10 | 0.778446490449594 | -0.0148168637195771 | 0.551778338514522 | 95.6313102226846 | 23.2582306154573 | 20.0138504155125 | 0.98569947061312 |
| HFpEF_BBJ | GCST90274825 | CCL3 | Egger | 14 | 0.0734589298185492 | 0.0587709168288028 | 0.211328863058405 | 1.07622433503549 | 0.959-1.208 | 7.73397724826792 | 13 | 0.860488862973826 | -0.0108320917805809 | 0.246415982844666 | 98.9246883669774 | 95.2496142951613 | 20.1515797325377 | 0.924850401657192 |
| HFpEF_BBJ | GCST90274825 | CCL3 | IVW_FE | 14 | 0.0227563114039905 | 0.0392499429222301 | 0.562063338755335 | 1.02301721154128 | 0.947-1.105 | 7.73397724826792 | 13 | 0.860488862973826 | -0.0108320917805809 | 0.246415982844666 | 98.9246883669774 | 95.2496142951613 | 20.1515797325377 | 0.924850401657192 |
| HFpEF_BBJ | GCST90274825 | CCL3 | IVW_RE | 14 | 0.0227563114039905 | 0.0392499429222301 | 0.562063338755335 | 1.02301721154128 | 0.947-1.105 | 7.73397724826792 | 13 | 0.860488862973826 | -0.0108320917805809 | 0.246415982844666 | 98.9246883669774 | 95.2496142951613 | 20.1515797325377 | 0.924850401657192 |
| HFpEF_BBJ | GCST90274825 | CCL3 | Simple_mode | 14 | -0.0779591644157803 | 0.104732282800012 | 0.456655001626447 | 0.9250021987775 | 0.753-1.136 | 7.73397724826792 | 13 | 0.860488862973826 | -0.0108320917805809 | 0.246415982844666 | 98.9246883669774 | 95.2496142951613 | 20.1515797325377 | 0.924850401657192 |
| HFpEF_BBJ | GCST90274825 | CCL3 | Weighted_median | 14 | 0.0383381534128985 | 0.0449818210970864 | 0.394045789093627 | 1.03908254278495 | 0.951-1.135 | 7.73397724826792 | 13 | 0.860488862973826 | -0.0108320917805809 | 0.246415982844666 | 98.9246883669774 | 95.2496142951613 | 20.1515797325377 | 0.924850401657192 |
| HFpEF_BBJ | GCST90274825 | CCL3 | Weighted_mode | 14 | 0.0478039061697339 | 0.0430608121464728 | 0.266934939063998 | 1.04896493960252 | 0.964-1.141 | 7.73397724826792 | 13 | 0.860488862973826 | -0.0108320917805809 | 0.246415982844666 | 98.9246883669774 | 95.2496142951613 | 20.1515797325377 | 0.924850401657192 |
| HFpEF_BBJ | GCST90274770 | CCL4 | Egger | 14 | 0.0318955195408162 | 0.0862898066736233 | 0.711656309782614 | 1.03240963303742 | 0.872-1.223 | 21.1972112236291 | 13 | 0.0691184906703561 | -0.0078564439366345 | 0.472199634384797 | 98.4425393754933 | 60.5187397926733 | 19.6990054419216 | 0.98569947061312 |

| outcome | gcst | gene | method | n_iv | beta | se | p | OR | OR_95CI | Q | Q_df | Q_p | egger_intercept | egger_intercept_p | I2_GX | mean_F | min_F | FDR |
|---|---|---|---|---|---|---|---|---|---|---|---|---|---|---|---|---|---|---|
| HFpEF_BBJ | GCST90274770 | CCL4 | IVW_FE | 14 | -0.0138695062472046 | 0.0447637192566695 | 0.756684067840133 | 0.98622623222834 | 0.903-1.077 | 21.1972112236291 | 13 | 0.0691184906703561 | -0.0078564439366345 | 0.472199634384797 | 98.4425393754933 | 60.5187397926733 | 19.6990054419216 | 0.98569947061312 |
| HFpEF_BBJ | GCST90274770 | CCL4 | IVW_RE | 14 | -0.0138695062472046 | 0.0571602146360129 | 0.808282234448643 | 0.98622623222834 | 0.882-1.103 | 21.1972112236291 | 13 | 0.0691184906703561 | -0.0078564439366345 | 0.472199634384797 | 98.4425393754933 | 60.5187397926733 | 19.6990054419216 | 0.98569947061312 |
| HFpEF_BBJ | GCST90274770 | CCL4 | Simple_mode | 14 | -0.004514401610627 | 0.149700115041824 | 0.975942400047028 | 0.995495772983831 | 0.742-1.335 | 21.1972112236291 | 13 | 0.0691184906703561 | -0.0078564439366345 | 0.472199634384797 | 98.4425393754933 | 60.5187397926733 | 19.6990054419216 | 0.98569947061312 |
| HFpEF_BBJ | GCST90274770 | CCL4 | Weighted_median | 14 | 0.0261043552145181 | 0.0517905384572855 | 0.614235273777176 | 1.02644805809192 | 0.927-1.136 | 21.1972112236291 | 13 | 0.0691184906703561 | -0.0078564439366345 | 0.472199634384797 | 98.4425393754933 | 60.5187397926733 | 19.6990054419216 | 0.98569947061312 |
| HFpEF_BBJ | GCST90274770 | CCL4 | Weighted_mode | 14 | 0.0344360991098599 | 0.0511596699659114 | 0.500877142616865 | 1.0350358865484 | 0.936-1.144 | 21.1972112236291 | 13 | 0.0691184906703561 | -0.0078564439366345 | 0.472199634384797 | 98.4425393754933 | 60.5187397926733 | 19.6990054419216 | 0.98569947061312 |
| HFpEF_BBJ | GCST90274823 | CCL7 | Egger | 12 | 0.345340915190901 | 0.236493270738612 | 0.144219500221708 | 1.41247137054297 | 0.889-2.245 | 6.10494047791431 | 11 | 0.866271278708195 | -0.0339404723082958 | 0.135131053578045 | 96.378386849271 | 27.8363721728563 | 19.8539960201768 | 0.98569947061312 |
| HFpEF_BBJ | GCST90274823 | CCL7 | IVW_FE | 12 | 0.012153406591546 | 0.078764230050945 | 0.877372337496884 | 1.01222755933576 | 0.867-1.181 | 6.10494047791431 | 11 | 0.866271278708195 | -0.0339404723082958 | 0.135131053578045 | 96.378386849271 | 27.8363721728563 | 19.8539960201768 | 0.98569947061312 |
| HFpEF_BBJ | GCST90274823 | CCL7 | IVW_RE | 12 | 0.012153406591546 | 0.078764230050945 | 0.877372337496884 | 1.01222755933576 | 0.867-1.181 | 6.10494047791431 | 11 | 0.866271278708195 | -0.0339404723082958 | 0.135131053578045 | 96.378386849271 | 27.8363721728563 | 19.8539960201768 | 0.98569947061312 |
| HFpEF_BBJ | GCST90274823 | CCL7 | Simple_mode | 12 | 0.0102211561755073 | 0.169999800894941 | 0.952056462337959 | 1.01027357061882 | 0.724-1.410 | 6.10494047791431 | 11 | 0.866271278708195 | -0.0339404723082958 | 0.135131053578045 | 96.378386849271 | 27.8363721728563 | 19.8539960201768 | 0.98569947061312 |
| HFpEF_BBJ | GCST90274823 | CCL7 | Weighted_median | 12 | 0.0109420844183319 | 0.105313266246063 | 0.917248435412916 | 1.0110021679705 | 0.822-1.243 | 6.10494047791431 | 11 | 0.866271278708195 | -0.0339404723082958 | 0.135131053578045 | 96.378386849271 | 27.8363721728563 | 19.8539960201768 | 0.98569947061312 |
| HFpEF_BBJ | GCST90274823 | CCL7 | Weighted_mode | 12 | -0.0228361680723737 | 0.174770042365998 | 0.896041042903729 | 0.977422603685809 | 0.694-1.377 | 6.10494047791431 | 11 | 0.866271278708195 | -0.0339404723082958 | 0.135131053578045 | 96.378386849271 | 27.8363721728563 | 19.8539960201768 | 0.98569947061312 |
| HFpEF_BBJ | GCST90274822 | CCL8 | Egger | 21 | 0.0213049911212835 | 0.0224589949564174 | 0.342815289741242 | 1.02153356279779 | 0.978-1.068 | 21.610621004299 | 20 | 0.36200754798743 | -0.0049281778449419 | 0.42215103732109 | 99.4652808314196 | 188.286531614104 | 19.662687893843 | 0.924850401657192 |
| HFpEF_BBJ | GCST90274822 | CCL8 | IVW_FE | 21 | 0.0118342185618344 | 0.0182199964110369 | 0.516003511719404 | 1.01190451997337 | 0.976-1.049 | 21.610621004299 | 20 | 0.36200754798743 | -0.0049281778449419 | 0.42215103732109 | 99.4652808314196 | 188.286531614104 | 19.662687893843 | 0.924850401657192 |
| HFpEF_BBJ | GCST90274822 | CCL8 | IVW_RE | 21 | 0.0118342185618344 | 0.0189394303656783 | 0.532072439596262 | 1.01190451997337 | 0.975-1.050 | 21.610621004299 | 20 | 0.36200754798743 | -0.0049281778449419 | 0.42215103732109 | 99.4652808314196 | 188.286531614104 | 19.662687893843 | 0.924850401657192 |
| HFpEF_BBJ | GCST90274822 | CCL8 | Simple_mode | 21 | 0.0369193464315933 | 0.0954345095288774 | 0.698863330133804 | 1.03760933056812 | 0.861-1.251 | 21.610621004299 | 20 | 0.36200754798743 | -0.0049281778449419 | 0.42215103732109 | 99.4652808314196 | 188.286531614104 | 19.662687893843 | 0.924850401657192 |
| HFpEF_BBJ | GCST90274822 | CCL8 | Weighted_median | 21 | 0.0154143631151513 | 0.0190337062470012 | 0.418028925055862 | 1.01553377718527 | 0.978-1.054 | 21.610621004299 | 20 | 0.36200754798743 | -0.0049281778449419 | 0.42215103732109 | 99.4652808314196 | 188.286531614104 | 19.662687893843 | 0.924850401657192 |
| HFpEF_BBJ | GCST90274822 | CCL8 | Weighted_mode | 21 | 0.0149372466107314 | 0.0188742211722801 | 0.428704800105242 | 1.01504936482913 | 0.978-1.053 | 21.610621004299 | 20 | 0.36200754798743 | -0.0049281778449419 | 0.42215103732109 | 99.4652808314196 | 188.286531614104 | 19.662687893843 | 0.924850401657192 |
| HFpEF_BBJ | GCST90274771 | CD244 | Egger | 15 | 0.008560190718828 | 0.109993497436375 | 0.937967644513466 | 1.0085969339195 | 0.813-1.251 | 8.3014790233298 | 14 | 0.873035713487546 | -0.0053369733559241 | 0.621082859041724 | 97.7947791050664 | 44.0967874057215 | 19.5443555267199 | 0.924850401657192 |
| HFpEF_BBJ | GCST90274771 | CD244 | IVW_FE | 15 | -0.0381344866123284 | 0.0563496190175285 | 0.498565916296304 | 0.96258347759487 | 0.862-1.075 | 8.3014790233298 | 14 | 0.873035713487546 | -0.0053369733559241 | 0.621082859041724 | 97.7947791050664 | 44.0967874057215 | 19.5443555267199 | 0.924850401657192 |
| HFpEF_BBJ | GCST90274771 | CD244 | IVW_RE | 15 | -0.0381344866123284 | 0.0563496190175285 | 0.498565916296304 | 0.96258347759487 | 0.862-1.075 | 8.3014790233298 | 14 | 0.873035713487546 | -0.0053369733559241 | 0.621082859041724 | 97.7947791050664 | 44.0967874057215 | 19.5443555267199 | 0.924850401657192 |
| HFpEF_BBJ | GCST90274771 | CD244 | Simple_mode | 15 | -0.0592253161639297 | 0.127236479886952 | 0.64159181034392 | 0.942494386011739 | 0.734-1.209 | 8.3014790233298 | 14 | 0.873035713487546 | -0.0053369733559241 | 0.621082859041724 | 97.7947791050664 | 44.0967874057215 | 19.5443555267199 | 0.924850401657192 |
| HFpEF_BBJ | GCST90274771 | CD244 | Weighted_median | 15 | -0.0357700081317588 | 0.0743741291415245 | 0.630554226379456 | 0.96486217842129 | 0.834-1.116 | 8.3014790233298 | 14 | 0.873035713487546 | -0.0053369733559241 | 0.621082859041724 | 97.7947791050664 | 44.0967874057215 | 19.5443555267199 | 0.924850401657192 |
| HFpEF_BBJ | GCST90274771 | CD244 | Weighted_mode | 15 | -0.0339341027246842 | 0.0726170762708023 | 0.640283847917422 | 0.966635201164751 | 0.838-1.114 | 8.3014790233298 | 14 | 0.873035713487546 | -0.0053369733559241 | 0.621082859041724 | 97.7947791050664 | 44.0967874057215 | 19.5443555267199 | 0.924850401657192 |
| HFpEF_BBJ | GCST90274832 | CD274 | Egger | 18 | 0.146915300359969 | 0.0934442561711747 | 0.115898615951165 | 1.15825585502107 | 0.964-1.391 | 16.0286991575581 | 17 | 0.521801315970375 | -0.015751555072747 | 0.114397805410552 | 96.5851072134826 | 27.7394938681552 | 19.7049375371803 | 0.970178245717634 |
| HFpEF_BBJ | GCST90274832 | CD274 | IVW_FE | 18 | 0.0177170333166756 | 0.0451061925981493 | 0.694478326025721 | 1.01787491094766 | 0.932-1.112 | 16.0286991575581 | 17 | 0.521801315970375 | -0.015751555072747 | 0.114397805410552 | 96.5851072134826 | 27.7394938681552 | 19.7049375371803 | 0.970178245717634 |
| HFpEF_BBJ | GCST90274832 | CD274 | IVW_RE | 18 | 0.0177170333166756 | 0.0451061925981493 | 0.694478326025721 | 1.01787491094766 | 0.932-1.112 | 16.0286991575581 | 17 | 0.521801315970375 | -0.015751555072747 | 0.114397805410552 | 96.5851072134826 | 27.7394938681552 | 19.7049375371803 | 0.970178245717634 |
| HFpEF_BBJ | GCST90274832 | CD274 | Simple_mode | 18 | 0.0832395084853116 | 0.0937870225844644 | 0.374789534709618 | 1.08680207569788 | 0.904-1.306 | 16.0286991575581 | 17 | 0.521801315970375 | -0.015751555072747 | 0.114397805410552 | 96.5851072134826 | 27.7394938681552 | 19.7049375371803 | 0.970178245717634 |
| HFpEF_BBJ | GCST90274832 | CD274 | Weighted_median | 18 | 0.0577056945059595 | 0.0644588836855495 | 0.370662757431659 | 1.05940316165442 | 0.934-1.202 | 16.0286991575581 | 17 | 0.521801315970375 | -0.015751555072747 | 0.114397805410552 | 96.5851072134826 | 27.7394938681552 | 19.7049375371803 | 0.970178245717634 |
| HFpEF_BBJ | GCST90274832 | CD274 | Weighted_mode | 18 | 0.0762367646133857 | 0.0653091942883211 | 0.243080942652931 | 1.07921806455836 | 0.950-1.227 | 16.0286991575581 | 17 | 0.521801315970375 | -0.015751555072747 | 0.114397805410552 | 96.5851072134826 | 27.7394938681552 | 19.7049375371803 | 0.970178245717634 |
| HFpEF_BBJ | GCST90274772 | CD40LG | Egger | 12 | -0.0414642548322364 | 0.0499453004815045 | 0.40642949135044 | 0.959383628057304 | 0.870-1.058 | 7.3918758916218 | 11 | 0.766519010596502 | -0.0042068348132401 | 0.637420538721156 | 99.2242225676615 | 128.332603278923 | 19.6230149388864 | 0.811351418389572 |
| HFpEF_BBJ | GCST90274772 | CD40LG | IVW_FE | 12 | -0.0570918389370527 | 0.0373508816217475 | 0.126381692635252 | 0.944507322834662 | 0.878-1.016 | 7.3918758916218 | 11 | 0.766519010596502 | -0.0042068348132401 | 0.637420538721156 | 99.2242225676615 | 128.332603278923 | 19.6230149388864 | 0.811351418389572 |
| HFpEF_BBJ | GCST90274772 | CD40LG | IVW_RE | 12 | -0.0570918389370527 | 0.0373508816217475 | 0.126381692635252 | 0.944507322834662 | 0.878-1.016 | 7.3918758916218 | 11 | 0.766519010596502 | -0.0042068348132401 | 0.637420538721156 | 99.2242225676615 | 128.332603278923 | 19.6230149388864 | 0.811351418389572 |
| HFpEF_BBJ | GCST90274772 | CD40LG | Simple_mode | 12 | -0.111074908246785 | 0.12776933010458 | 0.384661537847513 | 0.894871713147167 | 0.697-1.150 | 7.3918758916218 | 11 | 0.766519010596502 | -0.0042068348132401 | 0.637420538721156 | 99.2242225676615 | 128.332603278923 | 19.6230149388864 | 0.811351418389572 |
| HFpEF_BBJ | GCST90274772 | CD40LG | Weighted_median | 12 | -0.0533071934683682 | 0.0392224096975563 | 0.174114769980296 | 0.948088721080631 | 0.878-1.024 | 7.3918758916218 | 11 | 0.766519010596502 | -0.0042068348132401 | 0.637420538721156 | 99.2242225676615 | 128.332603278923 | 19.6230149388864 | 0.811351418389572 |
| HFpEF_BBJ | GCST90274772 | CD40LG | Weighted_mode | 12 | -0.0548336612089248 | 0.0388149182918675 | 0.157745269183545 | 0.946642598243447 | 0.877-1.021 | 7.3918758916218 | 11 | 0.766519010596502 | -0.0042068348132401 | 0.637420538721156 | 99.2242225676615 | 128.332603278923 | 19.6230149388864 | 0.811351418389572 |
| HFpEF_BBJ | GCST90274773 | CD5 | Egger | 13 | 0.115784076332338 | 0.241351179511904 | 0.631417404150015 | 1.12275341692263 | 0.700-1.802 | 14.496110516844 | 12 | 0.270154949034835 | -0.0116780925739392 | 0.643087621890524 | 96.8529448093876 | 29.3824664778799 | 19.8276966892132 | 0.98569947061312 |
| HFpEF_BBJ | GCST90274773 | CD5 | IVW_FE | 13 | 0.0122972928309175 | 0.0804949691939862 | 0.878578908134748 | 1.01237321543137 | 0.865-1.185 | 14.496110516844 | 12 | 0.270154949034835 | -0.0116780925739392 | 0.643087621890524 | 96.8529448093876 | 29.3824664778799 | 19.8276966892132 | 0.98569947061312 |
| HFpEF_BBJ | GCST90274773 | CD5 | IVW_RE | 13 | 0.0122972928309175 | 0.0884715958548967 | 0.889452462330456 | 1.01237321543137 | 0.851-1.204 | 14.496110516844 | 12 | 0.270154949034835 | -0.0116780925739392 | 0.643087621890524 | 96.8529448093876 | 29.3824664778799 | 19.8276966892132 | 0.98569947061312 |
| HFpEF_BBJ | GCST90274773 | CD5 | Simple_mode | 13 | -0.0048658647488635 | 0.192003559071667 | 0.97978171425063 | 0.995145954393127 | 0.683-1.450 | 14.496110516844 | 12 | 0.270154949034835 | -0.0116780925739392 | 0.643087621890524 | 96.8529448093876 | 29.3824664778799 | 19.8276966892132 | 0.98569947061312 |
| HFpEF_BBJ | GCST90274773 | CD5 | Weighted_median | 13 | 0.0101984668197148 | 0.10877342858891 | 0.925300755305627 | 1.01025064842237 | 0.816-1.250 | 14.496110516844 | 12 | 0.270154949034835 | -0.0116780925739392 | 0.643087621890524 | 96.8529448093876 | 29.3824664778799 | 19.8276966892132 | 0.98569947061312 |
| HFpEF_BBJ | GCST90274773 | CD5 | Weighted_mode | 13 | -0.0183261195480852 | 0.100375106205611 | 0.855130449984773 | 0.981840782668961 | 0.806-1.195 | 14.496110516844 | 12 | 0.270154949034835 | -0.0116780925739392 | 0.643087621890524 | 96.8529448093876 | 29.3824664778799 | 19.8276966892132 | 0.98569947061312 |
| HFpEF_BBJ | GCST90274774 | CD6 | Egger | 9 | 0.0831209083830009 | 0.051695313563967 | 0.107857023793336 | 1.08667318850368 | 0.982-1.203 | 7.4502372637872 | 8 | 0.488923037538151 | 0.0012986687713224 | 0.897786072512188 | 99.6288234081865 | 274.5678009111 | 20.4427642632771 | 0.521322997818155 |
| HFpEF_BBJ | GCST90274774 | CD6 | IVW_FE | 9 | 0.0873917278579484 | 0.0384165825389363 | 0.0229152966073914 | 1.09132409804823 | 1.012-1.177 | 7.4502372637872 | 8 | 0.488923037538151 | 0.0012986687713224 | 0.897786072512188 | 99.6288234081865 | 274.5678009111 | 20.4427642632771 | 0.521322997818155 |
| HFpEF_BBJ | GCST90274774 | CD6 | IVW_RE | 9 | 0.0873917278579484 | 0.0384165825389363 | 0.0229152966073914 | 1.09132409804823 | 1.012-1.177 | 7.4502372637872 | 8 | 0.488923037538151 | 0.0012986687713224 | 0.897786072512188 | 99.6288234081865 | 274.5678009111 | 20.4427642632771 | 0.521322997818155 |
| HFpEF_BBJ | GCST90274774 | CD6 | Simple_mode | 9 | 0.131432820036815 | 0.108676367752732 | 0.226510548257966 | 1.14046128900137 | 0.922-1.411 | 7.4502372637872 | 8 | 0.488923037538151 | 0.0012986687713224 | 0.897786072512188 | 99.6288234081865 | 274.5678009111 | 20.4427642632771 | 0.521322997818155 |
| HFpEF_BBJ | GCST90274774 | CD6 | Weighted_median | 9 | 0.081692743253168 | 0.041629206097318 | 0.0497170807456344 | 1.0851223474405 | 1.000-1.177 | 7.4502372637872 | 8 | 0.488923037538151 | 0.0012986687713224 | 0.897786072512188 | 99.6288234081865 | 274.5678009111 | 20.4427642632771 | 0.521322997818155 |
| HFpEF_BBJ | GCST90274774 | CD6 | Weighted_mode | 9 | 0.0821819317295427 | 0.0390866562702513 | 0.0355044919832758 | 1.0856533066473 | 1.006-1.172 | 7.4502372637872 | 8 | 0.488923037538151 | 0.0012986687713224 | 0.897786072512188 | 99.6288234081865 | 274.5678009111 | 20.4427642632771 | 0.521322997818155 |
| HFpEF_BBJ | GCST90274775 | CDCP1 | Egger | 21 | -0.149840118692444 | 0.155111787594871 | 0.334037303671028 | 0.860845598543061 | 0.635-1.167 | 29.9114294717785 | 20 | 0.0713015882932428 | 0.0111553774202238 | 0.409924113582759 | 98.2552779955853 | 54.6704737325727 | 20.0968814566116 | 0.924850401657192 |
| HFpEF_BBJ | GCST90274775 | CDCP1 | IVW_FE | 21 | -0.0352819528460283 | 0.0557990443457469 | 0.527188321611334 | 0.965333199440269 | 0.865-1.077 | 29.9114294717785 | 20 | 0.0713015882932428 | 0.0111553774202238 | 0.409924113582759 | 98.2552779955853 | 54.6704737325727 | 20.0968814566116 | 0.924850401657192 |
| HFpEF_BBJ | GCST90274775 | CDCP1 | IVW_RE | 21 | -0.0352819528460283 | 0.0682386375902695 | 0.605129794628101 | 0.965333199440269 | 0.844-1.103 | 29.9114294717785 | 20 | 0.0713015882932428 | 0.0111553774202238 | 0.409924113582759 | 98.2552779955853 | 54.6704737325727 | 20.0968814566116 | 0.924850401657192 |
| HFpEF_BBJ | GCST90274775 | CDCP1 | Simple_mode | 21 | 0.146330220506907 | 0.141155990542386 | 0.29989615202633 | 1.15757838106312 | 0.878-1.527 | 29.9114294717785 | 20 | 0.0713015882932428 | 0.0111553774202238 | 0.409924113582759 | 98.2552779955853 | 54.6704737325727 | 20.0968814566116 | 0.924850401657192 |
| HFpEF_BBJ | GCST90274775 | CDCP1 | Weighted_median | 21 | -0.0262507108759638 | 0.0853421801622609 | 0.758391568887232 | 0.974090843823768 | 0.824-1.151 | 29.9114294717785 | 20 | 0.0713015882932428 | 0.0111553774202238 | 0.409924113582759 | 98.2552779955853 | 54.6704737325727 | 20.0968814566116 | 0.924850401657192 |
| HFpEF_BBJ | GCST90274775 | CDCP1 | Weighted_mode | 21 | -0.0024877767654099 | 0.0920292835913185 | 0.97843385422114 | 0.997515315186647 | 0.833-1.195 | 29.9114294717785 | 20 | 0.0713015882932428 | 0.0111553774202238 | 0.409924113582759 | 98.2552779955853 | 54.6704737325727 | 20.0968814566116 | 0.924850401657192 |
| HFpEF_BBJ | GCST90274776 | CSF1 | Egger | 14 | -0.3726958065923 | 0.234197175175608 | 0.111524941149457 | 0.688874752133477 | 0.435-1.090 | 18.1353328282076 | 13 | 0.1524482329695 | 0.0294539844482949 | 0.130962133736896 | 97.2092799304081 | 34.4548857054057 | 19.5915076592314 | 0.924850401657192 |
| HFpEF_BBJ | GCST90274776 | CSF1 | IVW_FE | 14 | -0.041509077983596 | 0.0729794716266358 | 0.569507177776369 | 0.959340626423473 | 0.831-1.107 | 18.1353328282076 | 13 | 0.1524482329695 | 0.0294539844482949 | 0.130962133736896 | 97.2092799304081 | 34.4548857054057 | 19.5915076592314 | 0.924850401657192 |
| HFpEF_BBJ | GCST90274776 | CSF1 | IVW_RE | 14 | -0.041509077983596 | 0.0861969311014609 | 0.630117856074131 | 0.959340626423473 | 0.810-1.136 | 18.1353328282076 | 13 | 0.1524482329695 | 0.0294539844482949 | 0.130962133736896 | 97.2092799304081 | 34.4548857054057 | 19.5915076592314 | 0.924850401657192 |
| HFpEF_BBJ | GCST90274776 | CSF1 | Simple_mode | 14 | 0.302120637984169 | 0.247684193186795 | 0.222547653080181 | 1.352724406812 | 0.832-2.198 | 18.1353328282076 | 13 | 0.1524482329695 | 0.0294539844482949 | 0.130962133736896 | 97.2092799304081 | 34.4548857054057 | 19.5915076592314 | 0.924850401657192 |
| HFpEF_BBJ | GCST90274776 | CSF1 | Weighted_median | 14 | -0.131021361509652 | 0.1065221388408 | 0.218700160702999 | 0.877199035895231 | 0.712-1.081 | 18.1353328282076 | 13 | 0.1524482329695 | 0.0294539844482949 | 0.130962133736896 | 97.2092799304081 | 34.4548857054057 | 19.5915076592314 | 0.924850401657192 |
| HFpEF_BBJ | GCST90274776 | CSF1 | Weighted_mode | 14 | -0.190310988023799 | 0.129359425123245 | 0.141242467500512 | 0.826701999541467 | 0.642-1.065 | 18.1353328282076 | 13 | 0.1524482329695 | 0.0294539844482949 | 0.130962133736896 | 97.2092799304081 | 34.4548857054057 | 19.5915076592314 | 0.924850401657192 |
| HFpEF_BBJ | GCST90274777 | CST5 | Egger | 33 | -0.0469920655050506 | 0.0347923137613168 | 0.176809170296243 | 0.954094967822041 | 0.891-1.021 | 27.0507728601568 | 32 | 0.715389866646408 | 0.0070988319377946 | 0.159533563100394 | 98.8881804748764 | 88.0127619444111 | 19.5588176949018 | 0.924850401657192 |
| HFpEF_BBJ | GCST90274777 | CST5 | IVW_FE | 33 | -0.0144643063972268 | 0.0259955192311079 | 0.577926935533355 | 0.985639799139989 | 0.937-1.037 | 27.0507728601568 | 32 | 0.715389866646408 | 0.0070988319377946 | 0.159533563100394 | 98.8881804748764 | 88.0127619444111 | 19.5588176949018 | 0.924850401657192 |
| HFpEF_BBJ | GCST90274777 | CST5 | IVW_RE | 33 | -0.0144643063972268 | 0.0259955192311079 | 0.577926935533355 | 0.985639799139989 | 0.937-1.037 | 27.0507728601568 | 32 | 0.715389866646408 | 0.0070988319377946 | 0.159533563100394 | 98.8881804748764 | 88.0127619444111 | 19.5588176949018 | 0.924850401657192 |
| HFpEF_BBJ | GCST90274777 | CST5 | Simple_mode | 33 | -0.0363742553863229 | 0.0839239830462085 | 0.664710342810978 | 0.964279339206177 | 0.818-1.137 | 27.0507728601568 | 32 | 0.715389866646408 | 0.0070988319377946 | 0.159533563100394 | 98.8881804748764 | 88.0127619444111 | 19.5588176949018 | 0.924850401657192 |
| HFpEF_BBJ | GCST90274777 | CST5 | Weighted_median | 33 | -0.0478672828929157 | 0.0314142297647566 | 0.127572364997539 | 0.95326029263093 | 0.896-1.014 | 27.0507728601568 | 32 | 0.715389866646408 | 0.0070988319377946 | 0.159533563100394 | 98.8881804748764 | 88.0127619444111 | 19.5588176949018 | 0.924850401657192 |
| HFpEF_BBJ | GCST90274777 | CST5 | Weighted_mode | 33 | -0.0363742553863229 | 0.032031727054572 | 0.256136738978813 | 0.964279339206177 | 0.906-1.027 | 27.0507728601568 | 32 | 0.715389866646408 | 0.0070988319377946 | 0.159533563100394 | 98.8881804748764 | 88.0127619444111 | 19.5588176949018 | 0.924850401657192 |
| HFpEF_BBJ | GCST90274778 | CX3CL1 | Egger | 17 | -0.344289784422686 | 0.258189536118581 | 0.182375348421699 | 0.708723521252653 | 0.427-1.176 | 26.0827306475908 | 16 | 0.0528752282752224 | 0.026685488961672 | 0.237955669828192 | 96.3744744198841 | 26.0885914322343 | 19.6253590700421 | 0.924850401657192 |
| HFpEF_BBJ | GCST90274778 | CX3CL1 | IVW_FE | 17 | -0.0535467956262483 | 0.0612241845425677 | 0.381790486948713 | 0.94786158418953 | 0.841-1.069 | 26.0827306475908 | 16 | 0.0528752282752224 | 0.026685488961672 | 0.237955669828192 | 96.3744744198841 | 26.0885914322343 | 19.6253590700421 | 0.924850401657192 |
| HFpEF_BBJ | GCST90274778 | CX3CL1 | IVW_RE | 17 | -0.0535467956262483 | 0.0781698981861121 | 0.493340567902513 | 0.94786158418953 | 0.813-1.105 | 26.0827306475908 | 16 | 0.0528752282752224 | 0.026685488961672 | 0.237955669828192 | 96.3744744198841 | 26.0885914322343 | 19.6253590700421 | 0.924850401657192 |
| HFpEF_BBJ | GCST90274778 | CX3CL1 | Simple_mode | 17 | 0.010996456735981 | 0.132188676198266 | 0.933702384265148 | 1.01105713999599 | 0.780-1.310 | 26.0827306475908 | 16 | 0.0528752282752224 | 0.026685488961672 | 0.237955669828192 | 96.3744744198841 | 26.0885914322343 | 19.6253590700421 | 0.924850401657192 |
| HFpEF_BBJ | GCST90274778 | CX3CL1 | Weighted_median | 17 | 0.0410167904757008 | 0.0923598735261475 | 0.656972081801396 | 1.0418695988848 | 0.869-1.249 | 26.0827306475908 | 16 | 0.0528752282752224 | 0.026685488961672 | 0.237955669828192 | 96.3744744198841 | 26.0885914322343 | 19.6253590700421 | 0.924850401657192 |
| HFpEF_BBJ | GCST90274778 | CX3CL1 | Weighted_mode | 17 | 0.0762991527419169 | 0.114524677227849 | 0.505267576640036 | 1.07928539705404 | 0.862-1.351 | 26.0827306475908 | 16 | 0.0528752282752224 | 0.026685488961672 | 0.237955669828192 | 96.3744744198841 | 26.0885914322343 | 19.6253590700421 | 0.924850401657192 |
| HFpEF_BBJ | GCST90274779 | CXCL1 | Egger | 15 | -0.0117213968621791 | 0.0701474871683639 | 0.867294150487115 | 0.988347031092007 | 0.861-1.134 | 12.6109148740959 | 14 | 0.557362990180673 | -0.0030413508792403 | 0.742626974258184 | 98.3531803191385 | 56.863512198221 | 19.8594595051379 | 0.924850401657192 |
| HFpEF_BBJ | GCST90274779 | CXCL1 | IVW_FE | 15 | -0.0298055246980823 | 0.043449054578092 | 0.492720753294821 | 0.970634279589266 | 0.891-1.057 | 12.6109148740959 | 14 | 0.557362990180673 | -0.0030413508792403 | 0.742626974258184 | 98.3531803191385 | 56.863512198221 | 19.8594595051379 | 0.924850401657192 |
| HFpEF_BBJ | GCST90274779 | CXCL1 | IVW_RE | 15 | -0.0298055246980823 | 0.043449054578092 | 0.492720753294821 | 0.970634279589266 | 0.891-1.057 | 12.6109148740959 | 14 | 0.557362990180673 | -0.0030413508792403 | 0.742626974258184 | 98.3531803191385 | 56.863512198221 | 19.8594595051379 | 0.924850401657192 |
| HFpEF_BBJ | GCST90274779 | CXCL1 | Simple_mode | 15 | -0.0317882732493445 | 0.107690464771994 | 0.767854947540385 | 0.968711662540553 | 0.784-1.196 | 12.6109148740959 | 14 | 0.557362990180673 | -0.0030413508792403 | 0.742626974258184 | 98.3531803191385 | 56.863512198221 | 19.8594595051379 | 0.924850401657192 |
| HFpEF_BBJ | GCST90274779 | CXCL1 | Weighted_median | 15 | -0.0551531650186608 | 0.0518560539805691 | 0.28751810528246 | 0.946340190639614 | 0.855-1.048 | 12.6109148740959 | 14 | 0.557362990180673 | -0.0030413508792403 | 0.742626974258184 | 98.3531803191385 | 56.863512198221 | 19.8594595051379 | 0.924850401657192 |
| HFpEF_BBJ | GCST90274779 | CXCL1 | Weighted_mode | 15 | -0.0492335340492617 | 0.0477230108107951 | 0.302235225059954 | 0.951958788946734 | 0.867-1.045 | 12.6109148740959 | 14 | 0.557362990180673 | -0.0030413508792403 | 0.742626974258184 | 98.3531803191385 | 56.863512198221 | 19.8594595051379 | 0.924850401657192 |
| HFpEF_BBJ | GCST90274780 | CXCL10 | Egger | 14 | 0.0712585780700794 | 0.372308215542963 | 0.848214775347693 | 1.07385886632414 | 0.518-2.228 | 17.7652835622829 | 13 | 0.166636563035427 | -0.0018556967314625 | 0.942896090473747 | 95.5058591109808 | 24.1651426494258 | 20.3226456815817 | 0.924850401657192 |
| HFpEF_BBJ | GCST90274780 | CXCL10 | IVW_FE | 14 | 0.0455240304398283 | 0.0802890931048364 | 0.570713211452827 | 1.04657615399707 | 0.894-1.225 | 17.7652835622829 | 13 | 0.166636563035427 | -0.0018556967314625 | 0.942896090473747 | 95.5058591109808 | 24.1651426494258 | 20.3226456815817 | 0.924850401657192 |

| outcome | gcst | gene | method | n_iv | beta | se | p | OR | OR_95CI | Q | Q_df | Q_p | egger_intercept | egger_intercept_p | I2_GX | mean_F | min_F | FDR |
|---|---|---|---|---|---|---|---|---|---|---|---|---|---|---|---|---|---|---|
| HFpEF_BBJ | GCST90274780 | CXCL10 | IVW_RE | 14 | 0.0455240304398283 | 0.093857924908783 | 0.627654149731115 | 1.04657615399707 | 0.871-1.258 | 17.7652835622829 | 13 | 0.166636563035427 | -0.0018556967314625 | 0.942896090473747 | 95.5058591109808 | 24.1651426494258 | 20.3226456815817 | 0.924850401657192 |
| HFpEF_BBJ | GCST90274780 | CXCL10 | Simple_mode | 14 | 0.0382793812847206 | 0.220674804495656 | 0.862285843000967 | 1.03902147548711 | 0.674-1.601 | 17.7652835622829 | 13 | 0.166636563035427 | -0.0018556967314625 | 0.942896090473747 | 95.5058591109808 | 24.1651426494258 | 20.3226456815817 | 0.924850401657192 |
| HFpEF_BBJ | GCST90274780 | CXCL10 | Weighted_median | 14 | 0.0278366875922384 | 0.118000488531326 | 0.813507819633868 | 1.02822774835947 | 0.816-1.296 | 17.7652835622829 | 13 | 0.166636563035427 | -0.0018556967314625 | 0.942896090473747 | 95.5058591109808 | 24.1651426494258 | 20.3226456815817 | 0.924850401657192 |
| HFpEF_BBJ | GCST90274780 | CXCL10 | Weighted_mode | 14 | -0.0623835806015636 | 0.153395025422355 | 0.684238761735031 | 0.939522435083535 | 0.696-1.269 | 17.7652835622829 | 13 | 0.166636563035427 | -0.0018556967314625 | 0.942896090473747 | 95.5058591109808 | 24.1651426494258 | 20.3226456815817 | 0.924850401657192 |
| HFpEF_BBJ | GCST90274781 | CXCL11 | Egger | 18 | 0.219602749320302 | 0.202833695144116 | 0.278953189440038 | 1.24558182406668 | 0.837-1.854 | 18.0196988562025 | 17 | 0.387599145180453 | -0.0195744724890653 | 0.262810445193211 | 97.0742062476442 | 34.441453854325 | 19.7368986831497 | 0.988573538303378 |
| HFpEF_BBJ | GCST90274781 | CXCL11 | IVW_FE | 18 | 0.0049163239168511 | 0.0647876772440822 | 0.939511683271208 | 1.00492842886643 | 0.885-1.141 | 18.0196988562025 | 17 | 0.387599145180453 | -0.0195744724890653 | 0.262810445193211 | 97.0742062476442 | 34.441453854325 | 19.7368986831497 | 0.988573538303378 |
| HFpEF_BBJ | GCST90274781 | CXCL11 | IVW_RE | 18 | 0.0049163239168511 | 0.0667024388992296 | 0.941244873753449 | 1.00492842886643 | 0.882-1.145 | 18.0196988562025 | 17 | 0.387599145180453 | -0.0195744724890653 | 0.262810445193211 | 97.0742062476442 | 34.441453854325 | 19.7368986831497 | 0.988573538303378 |
| HFpEF_BBJ | GCST90274781 | CXCL11 | Simple_mode | 18 | -0.100774266721976 | 0.136069275157247 | 0.458929939174457 | 0.90413710368441 | 0.692-1.180 | 18.0196988562025 | 17 | 0.387599145180453 | -0.0195744724890653 | 0.262810445193211 | 97.0742062476442 | 34.441453854325 | 19.7368986831497 | 0.988573538303378 |
| HFpEF_BBJ | GCST90274781 | CXCL11 | Weighted_median | 18 | -0.078516074570289 | 0.0897926750412554 | 0.381892214978476 | 0.92448719907765 | 0.775-1.102 | 18.0196988562025 | 17 | 0.387599145180453 | -0.0195744724890653 | 0.262810445193211 | 97.0742062476442 | 34.441453854325 | 19.7368986831497 | 0.988573538303378 |
| HFpEF_BBJ | GCST90274781 | CXCL11 | Weighted_mode | 18 | -0.109928987269344 | 0.116189404288971 | 0.344087962896766 | 0.895897753183504 | 0.713-1.125 | 18.0196988562025 | 17 | 0.387599145180453 | -0.0195744724890653 | 0.262810445193211 | 97.0742062476442 | 34.441453854325 | 19.7368986831497 | 0.988573538303378 |
| HFpEF_BBJ | GCST90274782 | CXCL5 | Egger | 16 | -0.0619324218390803 | 0.109862729721931 | 0.572940962818 | 0.939946404494239 | 0.758-1.166 | 8.25874993713359 | 15 | 0.912990448038606 | 0.0050467132698048 | 0.655280882595183 | 98.9186336894211 | 87.1638990940327 | 19.6788964893437 | 0.970178245717634 |
| HFpEF_BBJ | GCST90274782 | CXCL5 | IVW_FE | 16 | -0.0198384370144378 | 0.056386983946065 | 0.724968359437353 | 0.980357049924414 | 0.878-1.095 | 8.25874993713359 | 15 | 0.912990448038606 | 0.0050467132698048 | 0.655280882595183 | 98.9186336894211 | 87.1638990940327 | 19.6788964893437 | 0.970178245717634 |
| HFpEF_BBJ | GCST90274782 | CXCL5 | IVW_RE | 16 | -0.0198384370144378 | 0.056386983946065 | 0.724968359437353 | 0.980357049924414 | 0.878-1.095 | 8.25874993713359 | 15 | 0.912990448038606 | 0.0050467132698048 | 0.655280882595183 | 98.9186336894211 | 87.1638990940327 | 19.6788964893437 | 0.970178245717634 |
| HFpEF_BBJ | GCST90274782 | CXCL5 | Simple_mode | 16 | -0.0437668728857971 | 0.113285634735325 | 0.699244221363609 | 0.957177075393986 | 0.767-1.195 | 8.25874993713359 | 15 | 0.912990448038606 | 0.0050467132698048 | 0.655280882595183 | 98.9186336894211 | 87.1638990940327 | 19.6788964893437 | 0.970178245717634 |
| HFpEF_BBJ | GCST90274782 | CXCL5 | Weighted_median | 16 | -0.0331123956076371 | 0.0733971831439168 | 0.651888744308541 | 0.967429818615833 | 0.838-1.117 | 8.25874993713359 | 15 | 0.912990448038606 | 0.0050467132698048 | 0.655280882595183 | 98.9186336894211 | 87.1638990940327 | 19.6788964893437 | 0.970178245717634 |
| HFpEF_BBJ | GCST90274782 | CXCL5 | Weighted_mode | 16 | -0.0274603097661346 | 0.0758048134140943 | 0.717165059760062 | 0.972913296943428 | 0.839-1.129 | 8.25874993713359 | 15 | 0.912990448038606 | 0.0050467132698048 | 0.655280882595183 | 98.9186336894211 | 87.1638990940327 | 19.6788964893437 | 0.970178245717634 |
| HFpEF_BBJ | GCST90274783 | CXCL6 | Egger | 11 | -0.0027575229367077 | 0.0610167893621192 | 0.963953589023439 | 0.997246275537404 | 0.885-1.124 | 14.463328148092 | 10 | 0.152887119289912 | -0.0064356999470744 | 0.544482489565241 | 99.4593581868479 | 183.352232799632 | 19.5275116257295 | 0.924850401657192 |
| HFpEF_BBJ | GCST90274783 | CXCL6 | IVW_FE | 11 | -0.0282179731328564 | 0.0356120581837813 | 0.428144204020103 | 0.972176435361101 | 0.907-1.042 | 14.463328148092 | 10 | 0.152887119289912 | -0.0064356999470744 | 0.544482489565241 | 99.4593581868479 | 183.352232799632 | 19.5275116257295 | 0.924850401657192 |
| HFpEF_BBJ | GCST90274783 | CXCL6 | IVW_RE | 11 | -0.0282179731328564 | 0.042828335304231 | 0.509984232410799 | 0.972176435361101 | 0.894-1.057 | 14.463328148092 | 10 | 0.152887119289912 | -0.0064356999470744 | 0.544482489565241 | 99.4593581868479 | 183.352232799632 | 19.5275116257295 | 0.924850401657192 |
| HFpEF_BBJ | GCST90274783 | CXCL6 | Simple_mode | 11 | -0.0854517430916248 | 0.125846096800187 | 0.497126567014747 | 0.918097446529533 | 0.717-1.175 | 14.463328148092 | 10 | 0.152887119289912 | -0.0064356999470744 | 0.544482489565241 | 99.4593581868479 | 183.352232799632 | 19.5275116257295 | 0.924850401657192 |
| HFpEF_BBJ | GCST90274783 | CXCL6 | Weighted_median | 11 | -0.0054622179418786 | 0.0403261095691212 | 0.892255184368473 | 0.994552672845964 | 0.919-1.076 | 14.463328148092 | 10 | 0.152887119289912 | -0.0064356999470744 | 0.544482489565241 | 99.4593581868479 | 183.352232799632 | 19.5275116257295 | 0.924850401657192 |
| HFpEF_BBJ | GCST90274783 | CXCL6 | Weighted_mode | 11 | -0.0114129888568222 | 0.0397101272225617 | 0.773800310170986 | 0.988651892236858 | 0.915-1.069 | 14.463328148092 | 10 | 0.152887119289912 | -0.0064356999470744 | 0.544482489565241 | 99.4593581868479 | 183.352232799632 | 19.5275116257295 | 0.924850401657192 |
| HFpEF_BBJ | GCST90274817 | CXCL8 | Egger | 19 | -0.0661122371040432 | 0.113779209363613 | 0.561201854066961 | 0.936025801570483 | 0.749-1.170 | 9.99488325769437 | 18 | 0.932073242559667 | 0.0029056778933799 | 0.810179803980791 | 95.9403862751891 | 24.5411645515154 | 19.6224093159788 | 0.924850401657192 |
| HFpEF_BBJ | GCST90274817 | CXCL8 | IVW_FE | 19 | -0.0419140634204109 | 0.0528800852077809 | 0.42799649428343 | 0.958952186102472 | 0.865-1.064 | 9.99488325769437 | 18 | 0.932073242559667 | 0.0029056778933799 | 0.810179803980791 | 95.9403862751891 | 24.5411645515154 | 19.6224093159788 | 0.924850401657192 |
| HFpEF_BBJ | GCST90274817 | CXCL8 | IVW_RE | 19 | -0.0419140634204109 | 0.0528800852077809 | 0.42799649428343 | 0.958952186102472 | 0.865-1.064 | 9.99488325769437 | 18 | 0.932073242559667 | 0.0029056778933799 | 0.810179803980791 | 95.9403862751891 | 24.5411645515154 | 19.6224093159788 | 0.924850401657192 |
| HFpEF_BBJ | GCST90274817 | CXCL8 | Simple_mode | 19 | 0.0406684268358521 | 0.108429898470668 | 0.707610980906472 | 1.04150671261095 | 0.842-1.288 | 9.99488325769437 | 18 | 0.932073242559667 | 0.0029056778933799 | 0.810179803980791 | 95.9403862751891 | 24.5411645515154 | 19.6224093159788 | 0.924850401657192 |
| HFpEF_BBJ | GCST90274817 | CXCL8 | Weighted_median | 19 | -0.0164926098512184 | 0.0723910401526494 | 0.819780989676065 | 0.983642648629333 | 0.854-1.134 | 9.99488325769437 | 18 | 0.932073242559667 | 0.0029056778933799 | 0.810179803980791 | 95.9403862751891 | 24.5411645515154 | 19.6224093159788 | 0.924850401657192 |
| HFpEF_BBJ | GCST90274817 | CXCL8 | Weighted_mode | 19 | -0.0067993377603945 | 0.0747704409853588 | 0.927543307318163 | 0.993223725435505 | 0.858-1.150 | 9.99488325769437 | 18 | 0.932073242559667 | 0.0029056778933799 | 0.810179803980791 | 95.9403862751891 | 24.5411645515154 | 19.6224093159788 | 0.924850401657192 |
| HFpEF_BBJ | GCST90274784 | CXCL9 | Egger | 19 | -0.0269692080745674 | 0.105820064993737 | 0.798831915480843 | 0.973391213652552 | 0.791-1.198 | 18.6692139599405 | 18 | 0.412453177391466 | 0.002209869133301 | 0.818601233387672 | 95.6253658130134 | 21.6671601239202 | 19.5179327244375 | 0.98569947061312 |
| HFpEF_BBJ | GCST90274784 | CXCL9 | IVW_FE | 19 | -0.0063990579907092 | 0.0536687478950265 | 0.905091173676272 | 0.993621372379272 | 0.894-1.104 | 18.6692139599405 | 18 | 0.412453177391466 | 0.002209869133301 | 0.818601233387672 | 95.6253658130134 | 21.6671601239202 | 19.5179327244375 | 0.98569947061312 |
| HFpEF_BBJ | GCST90274784 | CXCL9 | IVW_RE | 19 | -0.0063990579907092 | 0.0546573066520801 | 0.906799840371534 | 0.993621372379272 | 0.893-1.106 | 18.6692139599405 | 18 | 0.412453177391466 | 0.002209869133301 | 0.818601233387672 | 95.6253658130134 | 21.6671601239202 | 19.5179327244375 | 0.98569947061312 |
| HFpEF_BBJ | GCST90274784 | CXCL9 | Simple_mode | 19 | 0.0021070801070268 | 0.117582602678978 | 0.985702674784878 | 1.0021093015603 | 0.796-1.262 | 18.6692139599405 | 18 | 0.412453177391466 | 0.002209869133301 | 0.818601233387672 | 95.6253658130134 | 21.6671601239202 | 19.5179327244375 | 0.98569947061312 |
| HFpEF_BBJ | GCST90274784 | CXCL9 | Weighted_median | 19 | -0.0238530700316045 | 0.0743355681583818 | 0.748298548417965 | 0.976429165925136 | 0.844-1.130 | 18.6692139599405 | 18 | 0.412453177391466 | 0.002209869133301 | 0.818601233387672 | 95.6253658130134 | 21.6671601239202 | 19.5179327244375 | 0.98569947061312 |
| HFpEF_BBJ | GCST90274784 | CXCL9 | Weighted_mode | 19 | -0.0177901833420053 | 0.0795681310195325 | 0.823080796213185 | 0.982367127724087 | 0.841-1.148 | 18.6692139599405 | 18 | 0.412453177391466 | 0.002209869133301 | 0.818601233387672 | 95.6253658130134 | 21.6671601239202 | 19.5179327244375 | 0.98569947061312 |
| HFpEF_BBJ | GCST90274785 | DNER | Egger | 16 | -0.0650745205698302 | 0.137089109443331 | 0.635009552353747 | 0.936997635177914 | 0.716-1.226 | 15.0029997611353 | 15 | 0.451201153390954 | -0.001129682681368 | 0.9264283918586 | 97.8161699773233 | 47.3498532607012 | 19.8168574401665 | 0.836792127634447 |
| HFpEF_BBJ | GCST90274785 | DNER | IVW_FE | 16 | -0.0762482953868414 | 0.062253089396546 | 0.22064627775982 | 0.926586110937867 | 0.820-1.047 | 15.0029997611353 | 15 | 0.451201153390954 | -0.001129682681368 | 0.9264283918586 | 97.8161699773233 | 47.3498532607012 | 19.8168574401665 | 0.836792127634447 |
| HFpEF_BBJ | GCST90274785 | DNER | IVW_RE | 16 | -0.0762482953868414 | 0.062259313898632 | 0.220692429266228 | 0.926586110937867 | 0.820-1.047 | 15.0029997611353 | 15 | 0.451201153390954 | -0.001129682681368 | 0.9264283918586 | 97.8161699773233 | 47.3498532607012 | 19.8168574401665 | 0.836792127634447 |
| HFpEF_BBJ | GCST90274785 | DNER | Simple_mode | 16 | -0.117854618800922 | 0.16572291830324 | 0.476988426840967 | 0.888825261704421 | 0.642-1.230 | 15.0029997611353 | 15 | 0.451201153390954 | -0.001129682681368 | 0.9264283918586 | 97.8161699773233 | 47.3498532607012 | 19.8168574401665 | 0.836792127634447 |
| HFpEF_BBJ | GCST90274785 | DNER | Weighted_median | 16 | -0.0962606950035335 | 0.0875699249093443 | 0.271661748622295 | 0.908227214906608 | 0.765-1.078 | 15.0029997611353 | 15 | 0.451201153390954 | -0.001129682681368 | 0.9264283918586 | 97.8161699773233 | 47.3498532607012 | 19.8168574401665 | 0.836792127634447 |
| HFpEF_BBJ | GCST90274785 | DNER | Weighted_mode | 16 | -0.0974452176286189 | 0.0933263763356063 | 0.296423521232531 | 0.907152036134339 | 0.756-1.089 | 15.0029997611353 | 15 | 0.451201153390954 | -0.001129682681368 | 0.9264283918586 | 97.8161699773233 | 47.3498532607012 | 19.8168574401665 | 0.836792127634447 |
| HFpEF_BBJ | GCST90274758 | EIF4EBP1 | Egger | 12 | -0.122052936541015 | 0.277000650411758 | 0.659485742740499 | 0.885101513049907 | 0.514-1.523 | 11.0139835517293 | 11 | 0.442092521752332 | 0.0008894050970433 | 0.969333756971089 | 97.1788120827868 | 32.5121543635699 | 19.6600213599146 | 0.811351418389572 |
| HFpEF_BBJ | GCST90274758 | EIF4EBP1 | IVW_FE | 12 | -0.111866364681832 | 0.0769397270880536 | 0.145960715030601 | 0.89416374137262 | 0.769-1.040 | 11.0139835517293 | 11 | 0.442092521752332 | 0.0008894050970433 | 0.969333756971089 | 97.1788120827868 | 32.5121543635699 | 19.6600213599146 | 0.811351418389572 |
| HFpEF_BBJ | GCST90274758 | EIF4EBP1 | IVW_RE | 12 | -0.111866364681832 | 0.0769886156764301 | 0.146216880011287 | 0.89416374137262 | 0.769-1.040 | 11.0139835517293 | 11 | 0.442092521752332 | 0.0008894050970433 | 0.969333756971089 | 97.1788120827868 | 32.5121543635699 | 19.6600213599146 | 0.811351418389572 |
| HFpEF_BBJ | GCST90274758 | EIF4EBP1 | Simple_mode | 12 | -0.0100113955333744 | 0.167347960000592 | 0.952295947761391 | 0.990038551667528 | 0.713-1.374 | 11.0139835517293 | 11 | 0.442092521752332 | 0.0008894050970433 | 0.969333756971089 | 97.1788120827868 | 32.5121543635699 | 19.6600213599146 | 0.811351418389572 |
| HFpEF_BBJ | GCST90274758 | EIF4EBP1 | Weighted_median | 12 | -0.129849415175757 | 0.108921127441786 | 0.233205698846684 | 0.878227668722948 | 0.709-1.087 | 11.0139835517293 | 11 | 0.442092521752332 | 0.0008894050970433 | 0.969333756971089 | 97.1788120827868 | 32.5121543635699 | 19.6600213599146 | 0.811351418389572 |
| HFpEF_BBJ | GCST90274758 | EIF4EBP1 | Weighted_mode | 12 | -0.102515449514746 | 0.122859052531953 | 0.404047106965425 | 0.902564205466209 | 0.709-1.148 | 11.0139835517293 | 11 | 0.442092521752332 | 0.0008894050970433 | 0.969333756971089 | 97.1788120827868 | 32.5121543635699 | 19.6600213599146 | 0.811351418389572 |
| HFpEF_BBJ | GCST90274787 | FGF19 | Egger | 13 | -0.383350222821204 | 0.214480581555773 | 0.0738821760383901 | 0.681574154658218 | 0.448-1.038 | 11.9418936726762 | 12 | 0.450357476610507 | 0.0269436362497807 | 0.17145563860949 | 96.5172811084016 | 27.2919538702064 | 19.8767361111111 | 0.811351418389572 |
| HFpEF_BBJ | GCST90274787 | FGF19 | IVW_FE | 13 | -0.106427813393414 | 0.07068999146676 | 0.1321809270675 | 0.899039944461658 | 0.783-1.033 | 11.9418936726762 | 12 | 0.450357476610507 | 0.0269436362497807 | 0.17145563860949 | 96.5172811084016 | 27.2919538702064 | 19.8767361111111 | 0.811351418389572 |
| HFpEF_BBJ | GCST90274787 | FGF19 | IVW_RE | 13 | -0.106427813393414 | 0.07068999146676 | 0.1321809270675 | 0.899039944461658 | 0.783-1.033 | 11.9418936726762 | 12 | 0.450357476610507 | 0.0269436362497807 | 0.17145563860949 | 96.5172811084016 | 27.2919538702064 | 19.8767361111111 | 0.811351418389572 |
| HFpEF_BBJ | GCST90274787 | FGF19 | Simple_mode | 13 | -0.245341620086881 | 0.124994471447037 | 0.0496671194031655 | 0.782437196316797 | 0.612-1.000 | 11.9418936726762 | 12 | 0.450357476610507 | 0.0269436362497807 | 0.17145563860949 | 96.5172811084016 | 27.2919538702064 | 19.8767361111111 | 0.811351418389572 |
| HFpEF_BBJ | GCST90274787 | FGF19 | Weighted_median | 13 | -0.156381558067369 | 0.0974498767401147 | 0.108551390141779 | 0.85523280713086 | 0.707-1.035 | 11.9418936726762 | 12 | 0.450357476610507 | 0.0269436362497807 | 0.17145563860949 | 96.5172811084016 | 27.2919538702064 | 19.8767361111111 | 0.811351418389572 |
| HFpEF_BBJ | GCST90274787 | FGF19 | Weighted_mode | 13 | -0.186933025423342 | 0.105721511479579 | 0.0770334040100209 | 0.829499289888826 | 0.674-1.020 | 11.9418936726762 | 12 | 0.450357476610507 | 0.0269436362497807 | 0.17145563860949 | 96.5172811084016 | 27.2919538702064 | 19.8767361111111 | 0.811351418389572 |
| HFpEF_BBJ | GCST90274788 | FGF21 | Egger | 16 | 0.0046197039912334 | 0.150742358539514 | 0.975551572715076 | 1.00463039127474 | 0.748-1.350 | 12.573032304638 | 15 | 0.635239117065927 | -0.0106881276471179 | 0.448080080672511 | 97.6954934907999 | 40.7491348249842 | 19.5613260663934 | 0.800805524803352 |
| HFpEF_BBJ | GCST90274788 | FGF21 | IVW_FE | 16 | -0.100179044078538 | 0.0603282566061067 | 0.0968006678333722 | 0.904675426756443 | 0.804-1.018 | 12.573032304638 | 15 | 0.635239117065927 | -0.0106881276471179 | 0.448080080672511 | 97.6954934907999 | 40.7491348249842 | 19.5613260663934 | 0.800805524803352 |
| HFpEF_BBJ | GCST90274788 | FGF21 | IVW_RE | 16 | -0.100179044078538 | 0.0603282566061067 | 0.0968006678333722 | 0.904675426756443 | 0.804-1.018 | 12.573032304638 | 15 | 0.635239117065927 | -0.0106881276471179 | 0.448080080672511 | 97.6954934907999 | 40.7491348249842 | 19.5613260663934 | 0.800805524803352 |
| HFpEF_BBJ | GCST90274788 | FGF21 | Simple_mode | 16 | 0.0310655957450836 | 0.122675836012666 | 0.800088004781114 | 1.03155316716588 | 0.811-1.312 | 12.573032304638 | 15 | 0.635239117065927 | -0.0106881276471179 | 0.448080080672511 | 97.6954934907999 | 40.7491348249842 | 19.5613260663934 | 0.800805524803352 |
| HFpEF_BBJ | GCST90274788 | FGF21 | Weighted_median | 16 | -0.0486872808261771 | 0.0853447470640573 | 0.568353696650705 | 0.952478941558026 | 0.806-1.126 | 12.573032304638 | 15 | 0.635239117065927 | -0.0106881276471179 | 0.448080080672511 | 97.6954934907999 | 40.7491348249842 | 19.5613260663934 | 0.800805524803352 |
| HFpEF_BBJ | GCST90274788 | FGF21 | Weighted_mode | 16 | -0.0148972627084777 | 0.100017759166903 | 0.881596104801434 | 0.985213152534666 | 0.810-1.199 | 12.573032304638 | 15 | 0.635239117065927 | -0.0106881276471179 | 0.448080080672511 | 97.6954934907999 | 40.7491348249842 | 19.5613260663934 | 0.800805524803352 |
| HFpEF_BBJ | GCST90274789 | FGF23 | Egger | 15 | -0.0744223510496222 | 0.314568701827035 | 0.812978475177307 | 0.928279551193398 | 0.501-1.720 | 9.00921181225764 | 14 | 0.830460016758199 | 0.0090604981931216 | 0.687712458175863 | 96.4016573967438 | 27.2394258133754 | 19.6020421436004 | 0.924850401657192 |
| HFpEF_BBJ | GCST90274789 | FGF23 | IVW_FE | 15 | 0.0481580750838804 | 0.0771716590860942 | 0.532602397308406 | 1.0493365161727 | 0.902-1.221 | 9.00921181225764 | 14 | 0.830460016758199 | 0.0090604981931216 | 0.687712458175863 | 96.4016573967438 | 27.2394258133754 | 19.6020421436004 | 0.924850401657192 |
| HFpEF_BBJ | GCST90274789 | FGF23 | IVW_RE | 15 | 0.0481580750838804 | 0.0771716590860942 | 0.532602397308406 | 1.0493365161727 | 0.902-1.221 | 9.00921181225764 | 14 | 0.830460016758199 | 0.0090604981931216 | 0.687712458175863 | 96.4016573967438 | 27.2394258133754 | 19.6020421436004 | 0.924850401657192 |
| HFpEF_BBJ | GCST90274789 | FGF23 | Simple_mode | 15 | 0.109750034686636 | 0.146518121387017 | 0.453824454049896 | 1.11599907453229 | 0.837-1.487 | 9.00921181225764 | 14 | 0.830460016758199 | 0.0090604981931216 | 0.687712458175863 | 96.4016573967438 | 27.2394258133754 | 19.6020421436004 | 0.924850401657192 |
| HFpEF_BBJ | GCST90274789 | FGF23 | Weighted_median | 15 | 0.0680520328140178 | 0.101938107199829 | 0.504400530093263 | 1.07042100404679 | 0.877-1.307 | 9.00921181225764 | 14 | 0.830460016758199 | 0.0090604981931216 | 0.687712458175863 | 96.4016573967438 | 27.2394258133754 | 19.6020421436004 | 0.924850401657192 |
| HFpEF_BBJ | GCST90274789 | FGF23 | Weighted_mode | 15 | 0.0646060459636848 | 0.135279631346499 | 0.63295338046603 | 1.0667386955797 | 0.818-1.391 | 9.00921181225764 | 14 | 0.830460016758199 | 0.0090604981931216 | 0.687712458175863 | 96.4016573967438 | 27.2394258133754 | 19.6020421436004 | 0.924850401657192 |
| HFpEF_BBJ | GCST90274790 | FGF5 | Egger | 16 | 0.0985663664057253 | 0.0495251102360525 | 0.0465655910838587 | 1.10358764310935 | 1.001-1.216 | 18.8701520393101 | 15 | 0.219678387450671 | -0.0020923274686487 | 0.815340615751197 | 99.2563724430117 | 129.911494297835 | 19.5350504049881 | 0.323792831926838 |
| HFpEF_BBJ | GCST90274790 | FGF5 | IVW_FE | 16 | 0.090305698234566 | 0.0299159452073461 | 0.0025390562852982 | 1.09450882198332 | 1.032-1.161 | 18.8701520393101 | 15 | 0.219678387450671 | -0.0020923274686487 | 0.815340615751197 | 99.2563724430117 | 129.911494297835 | 19.5350504049881 | 0.323792831926838 |
| HFpEF_BBJ | GCST90274790 | FGF5 | IVW_RE | 16 | 0.090305698234566 | 0.0335540385586303 | 0.007116325976414 | 1.09450882198332 | 1.025-1.169 | 18.8701520393101 | 15 | 0.219678387450671 | -0.0020923274686487 | 0.815340615751197 | 99.2563724430117 | 129.911494297835 | 19.5350504049881 | 0.323792831926838 |
| HFpEF_BBJ | GCST90274790 | FGF5 | Simple_mode | 16 | 0.0054720755649499 | 0.11648706089199 | 0.962532496628391 | 1.00548707471679 | 0.800-1.263 | 18.8701520393101 | 15 | 0.219678387450671 | -0.0020923274686487 | 0.815340615751197 | 99.2563724430117 | 129.911494297835 | 19.5350504049881 | 0.323792831926838 |
| HFpEF_BBJ | GCST90274790 | FGF5 | Weighted_median | 16 | 0.111647162692797 | 0.0351494072982184 | 0.0014913588051716 | 1.1181182771952 | 1.044-1.198 | 18.8701520393101 | 15 | 0.219678387450671 | -0.0020923274686487 | 0.815340615751197 | 99.2563724430117 | 129.911494297835 | 19.5350504049881 | 0.323792831926838 |
| HFpEF_BBJ | GCST90274790 | FGF5 | Weighted_mode | 16 | 0.113592777579274 | 0.0372786111994621 | 0.0023103770312723 | 1.12029582240543 | 1.041-1.205 | 18.8701520393101 | 15 | 0.219678387450671 | -0.0020923274686487 | 0.815340615751197 | 99.2563724430117 | 129.911494297835 | 19.5350504049881 | 0.323792831926838 |
| HFpEF_BBJ | GCST90274791 | FLT3LG | Egger | 23 | 0.214852367194942 | 0.131221075595 | 0.101561275571752 | 1.23967886618733 | 0.959-1.603 | 16.9290893308625 | 22 | 0.767263502139325 | -0.0254538289555481 | 0.03344951227611 | 96.7140950437697 | 29.5203746115616 | 19.7488295184304 | 0.924850401657192 |
| HFpEF_BBJ | GCST90274791 | FLT3LG | IVW_FE | 23 | -0.0433857688198176 | 0.0497371156022502 | 0.383043828822268 | 0.957541928988459 | 0.869-1.056 | 16.9290893308625 | 22 | 0.767263502139325 | -0.0254538289555481 | 0.03344951227611 | 96.7140950437697 | 29.5203746115616 | 19.7488295184304 | 0.924850401657192 |
| HFpEF_BBJ | GCST90274791 | FLT3LG | IVW_RE | 23 | -0.0433857688198176 | 0.0497371156022502 | 0.383043828822268 | 0.957541928988459 | 0.869-1.056 | 16.9290893308625 | 22 | 0.767263502139325 | -0.0254538289555481 | 0.03344951227611 | 96.7140950437697 | 29.5203746115616 | 19.7488295184304 | 0.924850401657192 |
| HFpEF_BBJ | GCST90274791 | FLT3LG | Simple_mode | 23 | -0.138411133084562 | 0.147254422539409 | 0.347245512362786 | 0.870740627864701 | 0.652-1.162 | 16.9290893308625 | 22 | 0.767263502139325 | -0.0254538289555481 | 0.03344951227611 | 96.7140950437697 | 29.5203746115616 | 19.7488295184304 | 0.924850401657192 |
| HFpEF_BBJ | GCST90274791 | FLT3LG | Weighted_median | 23 | -0.0272309027199558 | 0.0770235845875523 | 0.723683796304777 | 0.973136515712068 | 0.837-1.132 | 16.9290893308625 | 22 | 0.767263502139325 | -0.0254538289555481 | 0.03344951227611 | 96.7140950437697 | 29.5203746115616 | 19.7488295184304 | 0.924850401657192 |
| HFpEF_BBJ | GCST90274791 | FLT3LG | Weighted_mode | 23 | 0.153915484353884 | 0.115925120056222 | 0.184272380124554 | 1.1663923042134 | 0.929-1.464 | 16.9290893308625 | 22 | 0.767263502139325 | -0.0254538289555481 | 0.03344951227611 | 96.7140950437697 | 29.5203746115616 | 19.7488295184304 | 0.924850401657192 |
| HFpEF_BBJ | GCST90274792 | GDNF | Egger | 9 | 0.219455694185022 | 0.308701577615815 | 0.477146722639428 | 1.24539866833037 | 0.680-2.281 | 8.30093760440219 | 8 | 0.404639387860422 | -0.0223048197806999 | 0.434359156968946 | 97.2057558061166 | 32.4172638225851 | 19.6867452863498 | 0.98569947061312 |
| HFpEF_BBJ | GCST90274792 | GDNF | IVW_FE | 9 | -0.0103889651799007 | 0.0901008241417735 | 0.908204346077946 | 0.98966481372202 | 0.829-1.181 | 8.30093760440219 | 8 | 0.404639387860422 | -0.0223048197806999 | 0.434359156968946 | 97.2057558061166 | 32.4172638225851 | 19.6867452863498 | 0.98569947061312 |
| HFpEF_BBJ | GCST90274792 | GDNF | IVW_RE | 9 | -0.0103889651799007 | 0.091779850227787 | 0.90987643441211 | 0.98966481372202 | 0.827-1.185 | 8.30093760440219 | 8 | 0.404639387860422 | -0.0223048197806999 | 0.434359156968946 | 97.2057558061166 | 32.4172638225851 | 19.6867452863498 | 0.98569947061312 |

| outcome | gcst | gene | method | n_iv | beta | se | p | OR | OR_95CI | Q | Q_df | Q_p | egger_intercept | egger_intercept_p | I2_GX | mean_F | min_F | FDR |
|---|---|---|---|---|---|---|---|---|---|---|---|---|---|---|---|---|---|---|
| HFpEF_BBJ | GCST90274792 | GDNF | Simple_mode | 9 | 0.108481204272985 | 0.193369634897801 | 0.574794579023763 | 1.11458395892563 | 0.763-1.628 | 8.30093760440219 | 8 | 0.404639387860422 | -0.0223048197806999 | 0.434359156968946 | 97.2057558061166 | 32.4172638225851 | 19.6867452863498 | 0.98569947061312 |
| HFpEF_BBJ | GCST90274792 | GDNF | Weighted_median | 9 | 0.0169906314200692 | 0.125456958200744 | 0.892271933968521 | 1.01713579316262 | 0.795-1.301 | 8.30093760440219 | 8 | 0.404639387860422 | -0.0223048197806999 | 0.434359156968946 | 97.2057558061166 | 32.4172638225851 | 19.6867452863498 | 0.98569947061312 |
| HFpEF_BBJ | GCST90274792 | GDNF | Weighted_mode | 9 | -0.0305241723500279 | 0.189164339231934 | 0.871807310455839 | 0.969936986127506 | 0.669-1.405 | 8.30093760440219 | 8 | 0.404639387860422 | -0.0223048197806999 | 0.434359156968946 | 97.2057558061166 | 32.4172638225851 | 19.6867452863498 | 0.98569947061312 |
| HFpEF_BBJ | GCST90274793 | HGF | Egger | 15 | 0.0573967464529079 | 0.196407373448751 | 0.770108363277946 | 1.05907591166446 | 0.721-1.556 | 9.19998838797471 | 14 | 0.818029819376159 | -0.0113904385229925 | 0.520670630939969 | 96.2320779396582 | 26.1808739329526 | 19.784704 | 0.924850401657192 |
| HFpEF_BBJ | GCST90274793 | HGF | IVW_FE | 15 | -0.0606498789763614 | 0.0692771342099138 | 0.381319590373892 | 0.941152699443796 | 0.822-1.078 | 9.19998838797471 | 14 | 0.818029819376159 | -0.0113904385229925 | 0.520670630939969 | 96.2320779396582 | 26.1808739329526 | 19.784704 | 0.924850401657192 |
| HFpEF_BBJ | GCST90274793 | HGF | IVW_RE | 15 | -0.0606498789763614 | 0.0692771342099138 | 0.381319590373892 | 0.941152699443796 | 0.822-1.078 | 9.19998838797471 | 14 | 0.818029819376159 | -0.0113904385229925 | 0.520670630939969 | 96.2320779396582 | 26.1808739329526 | 19.784704 | 0.924850401657192 |
| HFpEF_BBJ | GCST90274793 | HGF | Simple_mode | 15 | -0.172356007646907 | 0.127772064812121 | 0.177358354347007 | 0.841679475494813 | 0.655-1.081 | 9.19998838797471 | 14 | 0.818029819376159 | -0.0113904385229925 | 0.520670630939969 | 96.2320779396582 | 26.1808739329526 | 19.784704 | 0.924850401657192 |
| HFpEF_BBJ | GCST90274793 | HGF | Weighted_median | 15 | -0.12488739568864 | 0.0957417166397542 | 0.192090470714092 | 0.88259628113571 | 0.732-1.065 | 9.19998838797471 | 14 | 0.818029819376159 | -0.0113904385229925 | 0.520670630939969 | 96.2320779396582 | 26.1808739329526 | 19.784704 | 0.924850401657192 |
| HFpEF_BBJ | GCST90274793 | HGF | Weighted_mode | 15 | -0.120511201902984 | 0.109956992547005 | 0.273085388903931 | 0.886467157170667 | 0.715-1.100 | 9.19998838797471 | 14 | 0.818029819376159 | -0.0113904385229925 | 0.520670630939969 | 96.2320779396582 | 26.1808739329526 | 19.784704 | 0.924850401657192 |
| HFpEF_BBJ | GCST90274794 | IFNG | Egger | 10 | 0.0564770177981355 | 0.0982144381812687 | 0.565265709771279 | 1.05810229700021 | 0.873-1.283 | 7.92720943473478 | 9 | 0.541498124828592 | -0.0042939790874558 | 0.738763291153536 | 95.7777999579875 | 21.3364486813874 | 19.5364 | 0.924850401657192 |
| HFpEF_BBJ | GCST90274794 | IFNG | IVW_FE | 10 | 0.0290817872967405 | 0.0538330210067269 | 0.589043878083349 | 1.029508791773 | 0.926-1.144 | 7.92720943473478 | 9 | 0.541498124828592 | -0.0042939790874558 | 0.738763291153536 | 95.7777999579875 | 21.3364486813874 | 19.5364 | 0.924850401657192 |
| HFpEF_BBJ | GCST90274794 | IFNG | IVW_RE | 10 | 0.0290817872967405 | 0.0538330210067269 | 0.589043878083349 | 1.029508791773 | 0.926-1.144 | 7.92720943473478 | 9 | 0.541498124828592 | -0.0042939790874558 | 0.738763291153536 | 95.7777999579875 | 21.3364486813874 | 19.5364 | 0.924850401657192 |
| HFpEF_BBJ | GCST90274794 | IFNG | Simple_mode | 10 | 0.0829317590576858 | 0.125351011826885 | 0.508230013025306 | 1.08646766444122 | 0.850-1.389 | 7.92720943473478 | 9 | 0.541498124828592 | -0.0042939790874558 | 0.738763291153536 | 95.7777999579875 | 21.3364486813874 | 19.5364 | 0.924850401657192 |
| HFpEF_BBJ | GCST90274794 | IFNG | Weighted_median | 10 | -0.0420329359368679 | 0.0789393897185382 | 0.594399820661758 | 0.958838199818001 | 0.821-1.119 | 7.92720943473478 | 9 | 0.541498124828592 | -0.0042939790874558 | 0.738763291153536 | 95.7777999579875 | 21.3364486813874 | 19.5364 | 0.924850401657192 |
| HFpEF_BBJ | GCST90274794 | IFNG | Weighted_mode | 10 | 0.0312164298500899 | 0.0710800427805565 | 0.660536246234487 | 1.0317087722996 | 0.898-1.186 | 7.92720943473478 | 9 | 0.541498124828592 | -0.0042939790874558 | 0.738763291153536 | 95.7777999579875 | 21.3364486813874 | 19.5364 | 0.924850401657192 |
| HFpEF_BBJ | GCST90274795 | IL10 | Egger | 13 | -0.830618851553814 | 0.723754691558147 | 0.251112064325561 | 0.435779520024412 | 0.105-1.800 | 18.2764320997006 | 12 | 0.107551257414837 | 0.0482114701917601 | 0.32085450318676 | 95.8139333459476 | 23.582146357157 | 19.9132613852785 | 0.924850401657192 |
| HFpEF_BBJ | GCST90274795 | IL10 | IVW_FE | 13 | -0.123025995439813 | 0.101616587460967 | 0.226014956407685 | 0.884240676036776 | 0.725-1.079 | 18.2764320997006 | 12 | 0.107551257414837 | 0.0482114701917601 | 0.32085450318676 | 95.8139333459476 | 23.582146357157 | 19.9132613852785 | 0.924850401657192 |
| HFpEF_BBJ | GCST90274795 | IL10 | IVW_RE | 13 | -0.123025995439813 | 0.125406397363159 | 0.326583620172528 | 0.884240676036776 | 0.692-1.131 | 18.2764320997006 | 12 | 0.107551257414837 | 0.0482114701917601 | 0.32085450318676 | 95.8139333459476 | 23.582146357157 | 19.9132613852785 | 0.924850401657192 |
| HFpEF_BBJ | GCST90274795 | IL10 | Simple_mode | 13 | -0.0870951446226785 | 0.211951922382864 | 0.681131678660003 | 0.916589882885748 | 0.605-1.389 | 18.2764320997006 | 12 | 0.107551257414837 | 0.0482114701917601 | 0.32085450318676 | 95.8139333459476 | 23.582146357157 | 19.9132613852785 | 0.924850401657192 |
| HFpEF_BBJ | GCST90274795 | IL10 | Weighted_median | 13 | -0.107637476050375 | 0.14407762610761 | 0.455015426402989 | 0.897953066923845 | 0.677-1.191 | 18.2764320997006 | 12 | 0.107551257414837 | 0.0482114701917601 | 0.32085450318676 | 95.8139333459476 | 23.582146357157 | 19.9132613852785 | 0.924850401657192 |
| HFpEF_BBJ | GCST90274795 | IL10 | Weighted_mode | 13 | -0.112247312054227 | 0.178206659571539 | 0.528778601768992 | 0.893823176917538 | 0.630-1.267 | 18.2764320997006 | 12 | 0.107551257414837 | 0.0482114701917601 | 0.32085450318676 | 95.8139333459476 | 23.582146357157 | 19.9132613852785 | 0.924850401657192 |
| HFpEF_BBJ | GCST90274796 | IL10RA | Egger | 11 | 0.0868469564826929 | 0.099447057231546 | 0.382500449588481 | 1.09072973782841 | 0.898-1.325 | 15.2723411034468 | 10 | 0.122443751805271 | -0.0104639958684022 | 0.456095769145834 | 95.6442762510565 | 20.8817233272793 | 19.5275116257295 | 0.924850401657192 |
| HFpEF_BBJ | GCST90274796 | IL10RA | IVW_FE | 11 | 0.0318355544781491 | 0.0527154978074522 | 0.545901736934192 | 1.03234772638521 | 0.931-1.145 | 15.2723411034468 | 10 | 0.122443751805271 | -0.0104639958684022 | 0.456095769145834 | 95.6442762510565 | 20.8817233272793 | 19.5275116257295 | 0.924850401657192 |
| HFpEF_BBJ | GCST90274796 | IL10RA | IVW_RE | 11 | 0.0318355544781491 | 0.0651465047302153 | 0.62507086800156 | 1.03234772638521 | 0.909-1.173 | 15.2723411034468 | 10 | 0.122443751805271 | -0.0104639958684022 | 0.456095769145834 | 95.6442762510565 | 20.8817233272793 | 19.5275116257295 | 0.924850401657192 |
| HFpEF_BBJ | GCST90274796 | IL10RA | Simple_mode | 11 | -0.0610178910422078 | 0.11959638840042 | 0.609912443521545 | 0.94080640761829 | 0.744-1.189 | 15.2723411034468 | 10 | 0.122443751805271 | -0.0104639958684022 | 0.456095769145834 | 95.6442762510565 | 20.8817233272793 | 19.5275116257295 | 0.924850401657192 |
| HFpEF_BBJ | GCST90274796 | IL10RA | Weighted_median | 11 | 0.0552311214779991 | 0.0662348342163774 | 0.404355262926379 | 1.05678483212479 | 0.928-1.203 | 15.2723411034468 | 10 | 0.122443751805271 | -0.0104639958684022 | 0.456095769145834 | 95.6442762510565 | 20.8817233272793 | 19.5275116257295 | 0.924850401657192 |
| HFpEF_BBJ | GCST90274796 | IL10RA | Weighted_mode | 11 | 0.0496644678437957 | 0.0598308013204862 | 0.406492455257243 | 1.05091842028869 | 0.935-1.182 | 15.2723411034468 | 10 | 0.122443751805271 | -0.0104639958684022 | 0.456095769145834 | 95.6442762510565 | 20.8817233272793 | 19.5275116257295 | 0.924850401657192 |
| HFpEF_BBJ | GCST90274797 | IL10RB | Egger | 13 | 0.0643828842126593 | 0.0798028716225777 | 0.41979668486335 | 1.06650066686495 | 0.912-1.247 | 17.0457938276405 | 12 | 0.147882804328215 | -0.0028593370778226 | 0.783327194603512 | 99.2453058390208 | 132.773339768866 | 20.2833470507545 | 0.924850401657192 |
| HFpEF_BBJ | GCST90274797 | IL10RB | IVW_FE | 13 | 0.0482421145622687 | 0.0435816681026743 | 0.268321627606362 | 1.04942470557182 | 0.964-1.143 | 17.0457938276405 | 12 | 0.147882804328215 | -0.0028593370778226 | 0.783327194603512 | 99.2453058390208 | 132.773339768866 | 20.2833470507545 | 0.924850401657192 |
| HFpEF_BBJ | GCST90274797 | IL10RB | IVW_RE | 13 | 0.0482421145622687 | 0.0519423795782785 | 0.353012379623561 | 1.04942470557182 | 0.948-1.162 | 17.0457938276405 | 12 | 0.147882804328215 | -0.0028593370778226 | 0.783327194603512 | 99.2453058390208 | 132.773339768866 | 20.2833470507545 | 0.924850401657192 |
| HFpEF_BBJ | GCST90274797 | IL10RB | Simple_mode | 13 | -0.0116734195408892 | 0.160805007636068 | 0.942129494315 | 0.988394450472581 | 0.721-1.355 | 17.0457938276405 | 12 | 0.147882804328215 | -0.0028593370778226 | 0.783327194603512 | 99.2453058390208 | 132.773339768866 | 20.2833470507545 | 0.924850401657192 |
| HFpEF_BBJ | GCST90274797 | IL10RB | Weighted_median | 13 | 0.0887275714331884 | 0.0536600348258769 | 0.0982264788210983 | 1.0927829104888 | 0.984-1.214 | 17.0457938276405 | 12 | 0.147882804328215 | -0.0028593370778226 | 0.783327194603512 | 99.2453058390208 | 132.773339768866 | 20.2833470507545 | 0.924850401657192 |
| HFpEF_BBJ | GCST90274797 | IL10RB | Weighted_mode | 13 | 0.0844022762398662 | 0.0560288659253884 | 0.131962722963749 | 1.08806650908581 | 0.975-1.214 | 17.0457938276405 | 12 | 0.147882804328215 | -0.0028593370778226 | 0.783327194603512 | 99.2453058390208 | 132.773339768866 | 20.2833470507545 | 0.924850401657192 |
| HFpEF_BBJ | GCST90274798 | IL12B | Egger | 24 | 0.0254776810049102 | 0.0719522268907034 | 0.723270217651583 | 1.02580501107794 | 0.891-1.181 | 29.3178764232336 | 23 | 0.17000074743359 | -0.0028339128798282 | 0.763233278641671 | 99.1299702139869 | 117.843977200557 | 19.7698298700884 | 0.98569947061312 |
| HFpEF_BBJ | GCST90274798 | IL12B | IVW_FE | 24 | 0.0087567970000352 | 0.0397412229067658 | 0.825602138512282 | 1.00879524990636 | 0.933-1.091 | 29.3178764232336 | 23 | 0.17000074743359 | -0.0028339128798282 | 0.763233278641671 | 99.1299702139869 | 117.843977200557 | 19.7698298700884 | 0.98569947061312 |
| HFpEF_BBJ | GCST90274798 | IL12B | IVW_RE | 24 | 0.0087567970000352 | 0.0448687079777554 | 0.845263854752727 | 1.00879524990636 | 0.924-1.102 | 29.3178764232336 | 23 | 0.17000074743359 | -0.0028339128798282 | 0.763233278641671 | 99.1299702139869 | 117.843977200557 | 19.7698298700884 | 0.98569947061312 |
| HFpEF_BBJ | GCST90274798 | IL12B | Simple_mode | 24 | 0.101641850797557 | 0.10058345550997 | 0.312244997219437 | 1.10698693423477 | 0.909-1.348 | 29.3178764232336 | 23 | 0.17000074743359 | -0.0028339128798282 | 0.763233278641671 | 99.1299702139869 | 117.843977200557 | 19.7698298700884 | 0.98569947061312 |
| HFpEF_BBJ | GCST90274798 | IL12B | Weighted_median | 24 | 0.0298610245037269 | 0.0518895890351632 | 0.564971875478241 | 1.03031133597401 | 0.931-1.141 | 29.3178764232336 | 23 | 0.17000074743359 | -0.0028339128798282 | 0.763233278641671 | 99.1299702139869 | 117.843977200557 | 19.7698298700884 | 0.98569947061312 |
| HFpEF_BBJ | GCST90274798 | IL12B | Weighted_mode | 24 | 0.0356443815662719 | 0.0497198643548614 | 0.473433185610121 | 1.03628725810478 | 0.940-1.142 | 29.3178764232336 | 23 | 0.17000074743359 | -0.0028339128798282 | 0.763233278641671 | 99.1299702139869 | 117.843977200557 | 19.7698298700884 | 0.98569947061312 |
| HFpEF_BBJ | GCST90274799 | IL13 | Egger | 17 | -0.188327843374802 | 0.114413064245876 | 0.0997566699874215 | 0.828343095916069 | 0.662-1.037 | 11.6990904897794 | 16 | 0.764421269466212 | 0.0111700106647372 | 0.351984122741688 | 95.1700692355707 | 22.00761093107 | 19.6500334150145 | 0.800805524803352 |
| HFpEF_BBJ | GCST90274799 | IL13 | IVW_FE | 17 | -0.094433584844167 | 0.0539766627057793 | 0.0802001064091367 | 0.909888162983463 | 0.819-1.011 | 11.6990904897794 | 16 | 0.764421269466212 | 0.0111700106647372 | 0.351984122741688 | 95.1700692355707 | 22.00761093107 | 19.6500334150145 | 0.800805524803352 |
| HFpEF_BBJ | GCST90274799 | IL13 | IVW_RE | 17 | -0.094433584844167 | 0.0539766627057793 | 0.0802001064091367 | 0.909888162983463 | 0.819-1.011 | 11.6990904897794 | 16 | 0.764421269466212 | 0.0111700106647372 | 0.351984122741688 | 95.1700692355707 | 22.00761093107 | 19.6500334150145 | 0.800805524803352 |
| HFpEF_BBJ | GCST90274799 | IL13 | Simple_mode | 17 | -0.15985950779078 | 0.115508193053417 | 0.166368611569263 | 0.852263516939923 | 0.680-1.069 | 11.6990904897794 | 16 | 0.764421269466212 | 0.0111700106647372 | 0.351984122741688 | 95.1700692355707 | 22.00761093107 | 19.6500334150145 | 0.800805524803352 |
| HFpEF_BBJ | GCST90274799 | IL13 | Weighted_median | 17 | -0.128045627988414 | 0.0754687679253628 | 0.0897589834913931 | 0.879813234120729 | 0.759-1.020 | 11.6990904897794 | 16 | 0.764421269466212 | 0.0111700106647372 | 0.351984122741688 | 95.1700692355707 | 22.00761093107 | 19.6500334150145 | 0.800805524803352 |
| HFpEF_BBJ | GCST90274799 | IL13 | Weighted_mode | 17 | -0.141553315980683 | 0.0796241886005001 | 0.0754420044228288 | 0.868008895605661 | 0.743-1.015 | 11.6990904897794 | 16 | 0.764421269466212 | 0.0111700106647372 | 0.351984122741688 | 95.1700692355707 | 22.00761093107 | 19.6500334150145 | 0.800805524803352 |
| HFpEF_BBJ | GCST90274800 | IL15RA | Egger | 12 | 0.0637019308533515 | 0.0676529422906998 | 0.346398072422778 | 1.06577467686386 | 0.933-1.217 | 11.5297668651332 | 11 | 0.400005320226298 | -0.0080252176388501 | 0.456271477253745 | 98.152361624827 | 90.5932166026298 | 20.1390413046792 | 0.924850401657192 |
| HFpEF_BBJ | GCST90274800 | IL15RA | IVW_FE | 12 | 0.0247053821516786 | 0.0410084118967557 | 0.546876836490783 | 1.02501308888391 | 0.946-1.111 | 11.5297668651332 | 11 | 0.400005320226298 | -0.0080252176388501 | 0.456271477253745 | 98.152361624827 | 90.5932166026298 | 20.1390413046792 | 0.924850401657192 |
| HFpEF_BBJ | GCST90274800 | IL15RA | IVW_RE | 12 | 0.0247053821516786 | 0.0419842956215678 | 0.556234706351976 | 1.02501308888391 | 0.944-1.113 | 11.5297668651332 | 11 | 0.400005320226298 | -0.0080252176388501 | 0.456271477253745 | 98.152361624827 | 90.5932166026298 | 20.1390413046792 | 0.924850401657192 |
| HFpEF_BBJ | GCST90274800 | IL15RA | Simple_mode | 12 | 0.0165587840516281 | 0.114020692574306 | 0.884532334978412 | 1.01669664057727 | 0.813-1.271 | 11.5297668651332 | 11 | 0.400005320226298 | -0.0080252176388501 | 0.456271477253745 | 98.152361624827 | 90.5932166026298 | 20.1390413046792 | 0.924850401657192 |
| HFpEF_BBJ | GCST90274800 | IL15RA | Weighted_median | 12 | 0.037857448427127 | 0.0457876562618322 | 0.408347777712193 | 1.03858317066096 | 0.949-1.136 | 11.5297668651332 | 11 | 0.400005320226298 | -0.0080252176388501 | 0.456271477253745 | 98.152361624827 | 90.5932166026298 | 20.1390413046792 | 0.924850401657192 |
| HFpEF_BBJ | GCST90274800 | IL15RA | Weighted_mode | 12 | 0.0447340138388906 | 0.0455261419956489 | 0.325804055514249 | 1.04574966797309 | 0.956-1.143 | 11.5297668651332 | 11 | 0.400005320226298 | -0.0080252176388501 | 0.456271477253745 | 98.152361624827 | 90.5932166026298 | 20.1390413046792 | 0.924850401657192 |
| HFpEF_BBJ | GCST90274801 | IL17A | Egger | 11 | -0.0258318629612658 | 0.221977437467748 | 0.90735806592883 | 0.97449892519848 | 0.631-1.506 | 7.44045915888357 | 10 | 0.683310591808476 | 0.0077494812353207 | 0.695813139636331 | 94.4283812263751 | 22.089498329826 | 19.6122448979592 | 0.924850401657192 |
| HFpEF_BBJ | GCST90274801 | IL17A | IVW_FE | 11 | 0.0549877609439336 | 0.0808979031649859 | 0.496683036422586 | 1.05652768369481 | 0.902-1.238 | 7.44045915888357 | 10 | 0.683310591808476 | 0.0077494812353207 | 0.695813139636331 | 94.4283812263751 | 22.089498329826 | 19.6122448979592 | 0.924850401657192 |
| HFpEF_BBJ | GCST90274801 | IL17A | IVW_RE | 11 | 0.0549877609439336 | 0.0808979031649859 | 0.496683036422586 | 1.05652768369481 | 0.902-1.238 | 7.44045915888357 | 10 | 0.683310591808476 | 0.0077494812353207 | 0.695813139636331 | 94.4283812263751 | 22.089498329826 | 19.6122448979592 | 0.924850401657192 |
| HFpEF_BBJ | GCST90274801 | IL17A | Simple_mode | 11 | 0.0521046233210937 | 0.165299722696864 | 0.752599927346957 | 1.05348595594725 | 0.762-1.457 | 7.44045915888357 | 10 | 0.683310591808476 | 0.0077494812353207 | 0.695813139636331 | 94.4283812263751 | 22.089498329826 | 19.6122448979592 | 0.924850401657192 |
| HFpEF_BBJ | GCST90274801 | IL17A | Weighted_median | 11 | 0.0622248641081394 | 0.112731868965893 | 0.580967361288549 | 1.06420161857282 | 0.853-1.327 | 7.44045915888357 | 10 | 0.683310591808476 | 0.0077494812353207 | 0.695813139636331 | 94.4283812263751 | 22.089498329826 | 19.6122448979592 | 0.924850401657192 |
| HFpEF_BBJ | GCST90274801 | IL17A | Weighted_mode | 11 | 0.0778121060311432 | 0.139558962488693 | 0.577146781348914 | 1.08091954132578 | 0.822-1.421 | 7.44045915888357 | 10 | 0.683310591808476 | 0.0077494812353207 | 0.695813139636331 | 94.4283812263751 | 22.089498329826 | 19.6122448979592 | 0.924850401657192 |
| HFpEF_BBJ | GCST90274802 | IL17C | Egger | 20 | -0.0968962795681095 | 0.123139901620142 | 0.43135233609498 | 0.907650143116073 | 0.713-1.155 | 15.1733818093782 | 19 | 0.711515711691114 | 0.0108005843396132 | 0.387954994928708 | 95.818706130654 | 23.159256506805 | 19.7291215006127 | 0.988573538303378 |
| HFpEF_BBJ | GCST90274802 | IL17C | IVW_FE | 20 | -0.0011442049068858 | 0.0535016364316619 | 0.982937459446627 | 0.998856449445954 | 0.899-1.109 | 15.1733818093782 | 19 | 0.711515711691114 | 0.0108005843396132 | 0.387954994928708 | 95.818706130654 | 23.159256506805 | 19.7291215006127 | 0.988573538303378 |
| HFpEF_BBJ | GCST90274802 | IL17C | IVW_RE | 20 | -0.0011442049068858 | 0.0535016364316619 | 0.982937459446627 | 0.998856449445954 | 0.899-1.109 | 15.1733818093782 | 19 | 0.711515711691114 | 0.0108005843396132 | 0.387954994928708 | 95.818706130654 | 23.159256506805 | 19.7291215006127 | 0.988573538303378 |
| HFpEF_BBJ | GCST90274802 | IL17C | Simple_mode | 20 | 0.135950471167687 | 0.13344425108625 | 0.308306935049652 | 1.14562515071369 | 0.882-1.488 | 15.1733818093782 | 19 | 0.711515711691114 | 0.0108005843396132 | 0.387954994928708 | 95.818706130654 | 23.159256506805 | 19.7291215006127 | 0.988573538303378 |
| HFpEF_BBJ | GCST90274802 | IL17C | Weighted_median | 20 | 0.0414424663766785 | 0.0793782007789142 | 0.601608532396895 | 1.04231319207178 | 0.892-1.218 | 15.1733818093782 | 19 | 0.711515711691114 | 0.0108005843396132 | 0.387954994928708 | 95.818706130654 | 23.159256506805 | 19.7291215006127 | 0.988573538303378 |
| HFpEF_BBJ | GCST90274802 | IL17C | Weighted_mode | 20 | 0.0677107761087874 | 0.102104264577509 | 0.507232401656881 | 1.0700557780232 | 0.876-1.307 | 15.1733818093782 | 19 | 0.711515711691114 | 0.0108005843396132 | 0.387954994928708 | 95.818706130654 | 23.159256506805 | 19.7291215006127 | 0.988573538303378 |
| HFpEF_BBJ | GCST90274803 | IL18 | Egger | 16 | 0.16929313435099 | 0.169298402136966 | 0.317325566124584 | 1.18446729609175 | 0.850-1.651 | 23.0229516538376 | 15 | 0.0836537739227889 | -0.0107282204852936 | 0.496635288000002 | 96.8763140752581 | 35.8301061803376 | 19.69140625 | 0.924850401657192 |
| HFpEF_BBJ | GCST90274803 | IL18 | IVW_FE | 16 | 0.065440159335162 | 0.0578239515666724 | 0.257754811462258 | 1.06762884778187 | 0.953-1.196 | 23.0229516538376 | 15 | 0.0836537739227889 | -0.0107282204852936 | 0.496635288000002 | 96.8763140752581 | 35.8301061803376 | 19.69140625 | 0.924850401657192 |
| HFpEF_BBJ | GCST90274803 | IL18 | IVW_RE | 16 | 0.065440159335162 | 0.0716378656786992 | 0.360987199091168 | 1.06762884778187 | 0.928-1.229 | 23.0229516538376 | 15 | 0.0836537739227889 | -0.0107282204852936 | 0.496635288000002 | 96.8763140752581 | 35.8301061803376 | 19.69140625 | 0.924850401657192 |
| HFpEF_BBJ | GCST90274803 | IL18 | Simple_mode | 16 | 0.133052481897441 | 0.164692395140882 | 0.419156905076755 | 1.14230994735126 | 0.827-1.578 | 23.0229516538376 | 15 | 0.0836537739227889 | -0.0107282204852936 | 0.496635288000002 | 96.8763140752581 | 35.8301061803376 | 19.69140625 | 0.924850401657192 |
| HFpEF_BBJ | GCST90274803 | IL18 | Weighted_median | 16 | 0.149750581471056 | 0.0850000409120712 | 0.0781080472705197 | 1.1615444958762 | 0.983-1.372 | 23.0229516538376 | 15 | 0.0836537739227889 | -0.0107282204852936 | 0.496635288000002 | 96.8763140752581 | 35.8301061803376 | 19.69140625 | 0.924850401657192 |
| HFpEF_BBJ | GCST90274803 | IL18 | Weighted_mode | 16 | 0.118239222286762 | 0.0917397348163774 | 0.197448476758832 | 1.12551332703674 | 0.940-1.347 | 23.0229516538376 | 15 | 0.0836537739227889 | -0.0107282204852936 | 0.496635288000002 | 96.8763140752581 | 35.8301061803376 | 19.69140625 | 0.924850401657192 |
| HFpEF_BBJ | GCST90274804 | IL18R1 | Egger | 18 | 0.0327717267029477 | 0.0353076176981462 | 0.353315645049215 | 1.03331463417848 | 0.964-1.107 | 12.8408387309447 | 17 | 0.746773985592166 | 0.0014045508932424 | 0.840697115982757 | 99.3398536006017 | 146.122583026374 | 19.7258501783591 | 0.811351418389572 |
| HFpEF_BBJ | GCST90274804 | IL18R1 | IVW_FE | 18 | 0.0375863397611767 | 0.0259398918647427 | 0.147343649791122 | 1.03830163992752 | 0.987-1.092 | 12.8408387309447 | 17 | 0.746773985592166 | 0.0014045508932424 | 0.840697115982757 | 99.3398536006017 | 146.122583026374 | 19.7258501783591 | 0.811351418389572 |
| HFpEF_BBJ | GCST90274804 | IL18R1 | IVW_RE | 18 | 0.0375863397611767 | 0.0259398918647427 | 0.147343649791122 | 1.03830163992752 | 0.987-1.092 | 12.8408387309447 | 17 | 0.746773985592166 | 0.0014045508932424 | 0.840697115982757 | 99.3398536006017 | 146.122583026374 | 19.7258501783591 | 0.811351418389572 |
| HFpEF_BBJ | GCST90274804 | IL18R1 | Simple_mode | 18 | 0.0693595380295423 | 0.0769409085499362 | 0.367341121786112 | 1.07182150047105 | 0.922-1.246 | 12.8408387309447 | 17 | 0.746773985592166 | 0.0014045508932424 | 0.840697115982757 | 99.3398536006017 | 146.122583026374 | 19.7258501783591 | 0.811351418389572 |
| HFpEF_BBJ | GCST90274804 | IL18R1 | Weighted_median | 18 | 0.0400498609148099 | 0.0291222481032742 | 0.169059387757542 | 1.04086267126354 | 0.983-1.102 | 12.8408387309447 | 17 | 0.746773985592166 | 0.0014045508932424 | 0.840697115982757 | 99.3398536006017 | 146.122583026374 | 19.7258501783591 | 0.811351418389572 |
| HFpEF_BBJ | GCST90274804 | IL18R1 | Weighted_mode | 18 | 0.0382365585077727 | 0.0265283838492299 | 0.149487185977727 | 1.03897698265488 | 0.986-1.094 | 12.8408387309447 | 17 | 0.746773985592166 | 0.0014045508932424 | 0.840697115982757 | 99.3398536006017 | 146.122583026374 | 19.7258501783591 | 0.811351418389572 |
| HFpEF_BBJ | GCST90274805 | IL1A | Egger | 14 | -0.0120836327429123 | 0.0901861902763451 | 0.893414119756675 | 0.987989081169795 | 0.828-1.179 | 7.8127566184564 | 13 | 0.855581163768697 | -0.0063782530724198 | 0.595682739155143 | 96.9750273055216 | 31.3241074044232 | 19.6122448979592 | 0.906129763426584 |
| HFpEF_BBJ | GCST90274805 | IL1A | IVW_FE | 14 | -0.0527308525334158 | 0.0475969613732077 | 0.267921530459291 | 0.948635300913593 | 0.864-1.041 | 7.8127566184564 | 13 | 0.855581163768697 | -0.0063782530724198 | 0.595682739155143 | 96.9750273055216 | 31.3241074044232 | 19.6122448979592 | 0.906129763426584 |
| HFpEF_BBJ | GCST90274805 | IL1A | IVW_RE | 14 | -0.0527308525334158 | 0.0475969613732077 | 0.267921530459291 | 0.948635300913593 | 0.864-1.041 | 7.8127566184564 | 13 | 0.855581163768697 | -0.0063782530724198 | 0.595682739155143 | 96.9750273055216 | 31.3241074044232 | 19.6122448979592 | 0.906129763426584 |
| HFpEF_BBJ | GCST90274805 | IL1A | Simple_mode | 14 | -0.0873828032786159 | 0.0977104311479172 | 0.371159403473744 | 0.916326255791117 | 0.757-1.110 | 7.8127566184564 | 13 | 0.855581163768697 | -0.0063782530724198 | 0.595682739155143 | 96.9750273055216 | 31.3241074044232 | 19.6122448979592 | 0.906129763426584 |

| outcome | gcst | gene | method | n_iv | beta | se | p | OR | OR_95CI | Q | Q_df | Q_p | egger_intercept | egger_intercept_p | I2_GX | mean_F | min_F | FDR |
|---|---|---|---|---|---|---|---|---|---|---|---|---|---|---|---|---|---|---|
| HFpEF_BBJ | GCST90274805 | IL1A | Weighted_median | 14 | -0.0525416135687232 | 0.0621385801028512 | 0.397800800448079 | 0.948814836662853 | 0.840-1.072 | 7.8127566184564 | 13 | 0.855581163768697 | -0.0063782530724198 | 0.595682739155143 | 96.9750273055216 | 31.3241074044232 | 19.6122448979592 | 0.906129763426584 |
| HFpEF_BBJ | GCST90274805 | IL1A | Weighted_mode | 14 | -0.0555405871322586 | 0.061905957133261 | 0.369624594780864 | 0.945973628534491 | 0.838-1.068 | 7.8127566184564 | 13 | 0.855581163768697 | -0.0063782530724198 | 0.595682739155143 | 96.9750273055216 | 31.3241074044232 | 19.6122448979592 | 0.906129763426584 |
| HFpEF_BBJ | GCST90274806 | IL2 | Egger | 13 | -0.0348022875684449 | 0.219609157931123 | 0.874083500947786 | 0.965796347326438 | 0.628-1.485 | 13.1922909121061 | 12 | 0.35522052647918 | 0.0017839239005874 | 0.929668921750392 | 93.8957155224643 | 21.9178144700517 | 19.7470828983472 | 0.98569947061312 |
| HFpEF_BBJ | GCST90274806 | IL2 | IVW_FE | 13 | -0.0166266159673447 | 0.0696929671096263 | 0.811439421638918 | 0.98351084332989 | 0.858-1.127 | 13.1922909121061 | 12 | 0.35522052647918 | 0.0017839239005874 | 0.929668921750392 | 93.8957155224643 | 21.9178144700517 | 19.7470828983472 | 0.98569947061312 |
| HFpEF_BBJ | GCST90274806 | IL2 | IVW_RE | 13 | -0.0166266159673447 | 0.0730732530220298 | 0.820008891631116 | 0.98351084332989 | 0.852-1.135 | 13.1922909121061 | 12 | 0.35522052647918 | 0.0017839239005874 | 0.929668921750392 | 93.8957155224643 | 21.9178144700517 | 19.7470828983472 | 0.98569947061312 |
| HFpEF_BBJ | GCST90274806 | IL2 | Simple_mode | 13 | -0.151394789205278 | 0.187245163680294 | 0.418781065656654 | 0.859508307068068 | 0.595-1.241 | 13.1922909121061 | 12 | 0.35522052647918 | 0.0017839239005874 | 0.929668921750392 | 93.8957155224643 | 21.9178144700517 | 19.7470828983472 | 0.98569947061312 |
| HFpEF_BBJ | GCST90274806 | IL2 | Weighted_median | 13 | -0.110164544955924 | 0.101716416250737 | 0.27878369812281 | 0.895686742434929 | 0.734-1.093 | 13.1922909121061 | 12 | 0.35522052647918 | 0.0017839239005874 | 0.929668921750392 | 93.8957155224643 | 21.9178144700517 | 19.7470828983472 | 0.98569947061312 |
| HFpEF_BBJ | GCST90274806 | IL2 | Weighted_mode | 13 | -0.151394789205278 | 0.154628581267202 | 0.327537136718504 | 0.859508307068068 | 0.635-1.164 | 13.1922909121061 | 12 | 0.35522052647918 | 0.0017839239005874 | 0.929668921750392 | 93.8957155224643 | 21.9178144700517 | 19.7470828983472 | 0.98569947061312 |
| HFpEF_BBJ | GCST90274807 | IL20 | Egger | 6 | -0.300983398916621 | 0.265645257093511 | 0.257202677573967 | 0.740090058941502 | 0.440-1.246 | 4.4144759157533 | 5 | 0.491407155329084 | 0.008700252599651 | 0.773514982012207 | 95.5277540672663 | 20.5452375296357 | 20.0198882314267 | 0.417889701447299 |
| HFpEF_BBJ | GCST90274807 | IL20 | IVW_FE | 6 | -0.229817214238658 | 0.0933064536193497 | 0.0137765835641967 | 0.794678845206524 | 0.662-0.954 | 4.4144759157533 | 5 | 0.491407155329084 | 0.008700252599651 | 0.773514982012207 | 95.5277540672663 | 20.5452375296357 | 20.0198882314267 | 0.417889701447299 |
| HFpEF_BBJ | GCST90274807 | IL20 | IVW_RE | 6 | -0.229817214238658 | 0.0933064536193497 | 0.0137765835641967 | 0.794678845206524 | 0.662-0.954 | 4.4144759157533 | 5 | 0.491407155329084 | 0.008700252599651 | 0.773514982012207 | 95.5277540672663 | 20.5452375296357 | 20.0198882314267 | 0.417889701447299 |
| HFpEF_BBJ | GCST90274807 | IL20 | Simple_mode | 6 | -0.262423333009713 | 0.141525187100066 | 0.0637031443026031 | 0.769185333232531 | 0.583-1.015 | 4.4144759157533 | 5 | 0.491407155329084 | 0.008700252599651 | 0.773514982012207 | 95.5277540672663 | 20.5452375296357 | 20.0198882314267 | 0.417889701447299 |
| HFpEF_BBJ | GCST90274807 | IL20 | Weighted_median | 6 | -0.246203467094537 | 0.128269169108837 | 0.0549301582873846 | 0.781763145666464 | 0.608-1.005 | 4.4144759157533 | 5 | 0.491407155329084 | 0.008700252599651 | 0.773514982012207 | 95.5277540672663 | 20.5452375296357 | 20.0198882314267 | 0.417889701447299 |
| HFpEF_BBJ | GCST90274807 | IL20 | Weighted_mode | 6 | -0.244966815969471 | 0.116753082156174 | 0.0358908858729985 | 0.782730511964115 | 0.623-0.984 | 4.4144759157533 | 5 | 0.491407155329084 | 0.008700252599651 | 0.773514982012207 | 95.5277540672663 | 20.5452375296357 | 20.0198882314267 | 0.417889701447299 |
| HFpEF_BBJ | GCST90274808 | IL20RA | Egger | 10 | -0.253667171999434 | 0.271538135155295 | 0.350207865572164 | 0.775950016966201 | 0.456-1.321 | 7.53900203234973 | 9 | 0.581185037695033 | 0.0231551395906766 | 0.35471189539095 | 95.9271402925889 | 22.606605050202 | 19.5354232166295 | 0.98569947061312 |
| HFpEF_BBJ | GCST90274808 | IL20RA | IVW_FE | 10 | -0.0116728532717278 | 0.0732292524095864 | 0.873352550804252 | 0.988395010170036 | 0.856-1.141 | 7.53900203234973 | 9 | 0.581185037695033 | 0.0231551395906766 | 0.35471189539095 | 95.9271402925889 | 22.606605050202 | 19.5354232166295 | 0.98569947061312 |
| HFpEF_BBJ | GCST90274808 | IL20RA | IVW_RE | 10 | -0.0116728532717278 | 0.0732292524095864 | 0.873352550804252 | 0.988395010170036 | 0.856-1.141 | 7.53900203234973 | 9 | 0.581185037695033 | 0.0231551395906766 | 0.35471189539095 | 95.9271402925889 | 22.606605050202 | 19.5354232166295 | 0.98569947061312 |
| HFpEF_BBJ | GCST90274808 | IL20RA | Simple_mode | 10 | -0.0517476038590543 | 0.129338227835171 | 0.689086401041801 | 0.949568504025847 | 0.737-1.224 | 7.53900203234973 | 9 | 0.581185037695033 | 0.0231551395906766 | 0.35471189539095 | 95.9271402925889 | 22.606605050202 | 19.5354232166295 | 0.98569947061312 |
| HFpEF_BBJ | GCST90274808 | IL20RA | Weighted_median | 10 | -0.0523881791181314 | 0.0957895938340355 | 0.584441337287467 | 0.948960428715162 | 0.787-1.145 | 7.53900203234973 | 9 | 0.581185037695033 | 0.0231551395906766 | 0.35471189539095 | 95.9271402925889 | 22.606605050202 | 19.5354232166295 | 0.98569947061312 |
| HFpEF_BBJ | GCST90274808 | IL20RA | Weighted_mode | 10 | -0.0638715487010686 | 0.118995652368683 | 0.591436642552759 | 0.938125495230072 | 0.743-1.185 | 7.53900203234973 | 9 | 0.581185037695033 | 0.0231551395906766 | 0.35471189539095 | 95.9271402925889 | 22.606605050202 | 19.5354232166295 | 0.98569947061312 |
| HFpEF_BBJ | GCST90274809 | IL22RA1 | Egger | 10 | -0.0229251821146761 | 0.146566010850613 | 0.875705594287131 | 0.977335603221007 | 0.733-1.303 | 16.4991622585863 | 9 | 0.0571616446285812 | -0.0005885994763754 | 0.976502398607813 | 95.3456853854451 | 21.4045925318365 | 19.9019935903478 | 0.970178245717634 |
| HFpEF_BBJ | GCST90274809 | IL22RA1 | IVW_FE | 10 | -0.0266416677420278 | 0.0519272489116694 | 0.607911055930042 | 0.973710090754068 | 0.879-1.078 | 16.4991622585863 | 9 | 0.0571616446285812 | -0.0005885994763754 | 0.976502398607813 | 95.3456853854451 | 21.4045925318365 | 19.9019935903478 | 0.970178245717634 |
| HFpEF_BBJ | GCST90274809 | IL22RA1 | IVW_RE | 10 | -0.0266416677420278 | 0.0703080424857075 | 0.704741523049623 | 0.973710090754068 | 0.848-1.118 | 16.4991622585863 | 9 | 0.0571616446285812 | -0.0005885994763754 | 0.976502398607813 | 95.3456853854451 | 21.4045925318365 | 19.9019935903478 | 0.970178245717634 |
| HFpEF_BBJ | GCST90274809 | IL22RA1 | Simple_mode | 10 | 0.0534989929486266 | 0.127652122394023 | 0.675143116800713 | 1.05495592937224 | 0.821-1.355 | 16.4991622585863 | 9 | 0.0571616446285812 | -0.0005885994763754 | 0.976502398607813 | 95.3456853854451 | 21.4045925318365 | 19.9019935903478 | 0.970178245717634 |
| HFpEF_BBJ | GCST90274809 | IL22RA1 | Weighted_median | 10 | -0.0162017771870737 | 0.0698012577004817 | 0.816450271879057 | 0.983928765645471 | 0.858-1.128 | 16.4991622585863 | 9 | 0.0571616446285812 | -0.0005885994763754 | 0.976502398607813 | 95.3456853854451 | 21.4045925318365 | 19.9019935903478 | 0.970178245717634 |
| HFpEF_BBJ | GCST90274809 | IL22RA1 | Weighted_mode | 10 | -0.0074959561922746 | 0.0635173161334667 | 0.906056270033152 | 0.992532068419869 | 0.876-1.124 | 16.4991622585863 | 9 | 0.0571616446285812 | -0.0005885994763754 | 0.976502398607813 | 95.3456853854451 | 21.4045925318365 | 19.9019935903478 | 0.970178245717634 |
| HFpEF_BBJ | GCST90274810 | IL24 | Egger | 8 | -0.475672049862779 | 0.4745375334397 | 0.316154891781031 | 0.621467259104213 | 0.245-1.575 | 6.37323547941956 | 7 | 0.496905703799391 | 0.0284697938692084 | 0.450330142965659 | 95.9796001319953 | 21.9751637510127 | 19.8286851211073 | 0.859546754093866 |
| HFpEF_BBJ | GCST90274810 | IL24 | IVW_FE | 8 | -0.126672099009372 | 0.106924070814487 | 0.236139218157656 | 0.881022513393885 | 0.714-1.086 | 6.37323547941956 | 7 | 0.496905703799391 | 0.0284697938692084 | 0.450330142965659 | 95.9796001319953 | 21.9751637510127 | 19.8286851211073 | 0.859546754093866 |
| HFpEF_BBJ | GCST90274810 | IL24 | IVW_RE | 8 | -0.126672099009372 | 0.106924070814487 | 0.236139218157656 | 0.881022513393885 | 0.714-1.086 | 6.37323547941956 | 7 | 0.496905703799391 | 0.0284697938692084 | 0.450330142965659 | 95.9796001319953 | 21.9751637510127 | 19.8286851211073 | 0.859546754093866 |
| HFpEF_BBJ | GCST90274810 | IL24 | Simple_mode | 8 | -0.0593970593903951 | 0.180501634650181 | 0.742105348190469 | 0.942332532883947 | 0.662-1.342 | 6.37323547941956 | 7 | 0.496905703799391 | 0.0284697938692084 | 0.450330142965659 | 95.9796001319953 | 21.9751637510127 | 19.8286851211073 | 0.859546754093866 |
| HFpEF_BBJ | GCST90274810 | IL24 | Weighted_median | 8 | -0.110473104352478 | 0.139569603650846 | 0.428636549023913 | 0.895410412508472 | 0.681-1.177 | 6.37323547941956 | 7 | 0.496905703799391 | 0.0284697938692084 | 0.450330142965659 | 95.9796001319953 | 21.9751637510127 | 19.8286851211073 | 0.859546754093866 |
| HFpEF_BBJ | GCST90274810 | IL24 | Weighted_mode | 8 | -0.0009172453217615 | 0.182828983097113 | 0.995997063495092 | 0.999083175219139 | 0.698-1.430 | 6.37323547941956 | 7 | 0.496905703799391 | 0.0284697938692084 | 0.450330142965659 | 95.9796001319953 | 21.9751637510127 | 19.8286851211073 | 0.859546754093866 |
| HFpEF_BBJ | GCST90274811 | IL2RB | Egger | 7 | 0.213572085302074 | 0.509358656978882 | 0.674999765214246 | 1.23809274334082 | 0.456-3.360 | 31.5199109181157 | 6 | 2.01649612458784E-05 | -0.0229085383193477 | 0.655295878386244 | 96.0582965980136 | 21.7853634201025 | 19.812175094518 | 0.988573538303378 |
| HFpEF_BBJ | GCST90274811 | IL2RB | IVW_FE | 7 | 0.0037094593914816 | 0.0796375488119786 | 0.962848549201267 | 1.00371634795095 | 0.859-1.173 | 31.5199109181157 | 6 | 2.01649612458784E-05 | -0.0229085383193477 | 0.655295878386244 | 96.0582965980136 | 21.7853634201025 | 19.812175094518 | 0.988573538303378 |
| HFpEF_BBJ | GCST90274811 | IL2RB | IVW_RE | 7 | 0.0037094593914816 | 0.182530208462638 | 0.983786154156494 | 1.00371634795095 | 0.702-1.435 | 31.5199109181157 | 6 | 2.01649612458784E-05 | -0.0229085383193477 | 0.655295878386244 | 96.0582965980136 | 21.7853634201025 | 19.812175094518 | 0.988573538303378 |
| HFpEF_BBJ | GCST90274811 | IL2RB | Simple_mode | 7 | -0.173845453803362 | 0.206839749631487 | 0.400637194405974 | 0.840426772383575 | 0.560-1.261 | 31.5199109181157 | 6 | 2.01649612458784E-05 | -0.0229085383193477 | 0.655295878386244 | 96.0582965980136 | 21.7853634201025 | 19.812175094518 | 0.988573538303378 |
| HFpEF_BBJ | GCST90274811 | IL2RB | Weighted_median | 7 | -0.106904814810173 | 0.126973903201426 | 0.399819745841861 | 0.898611203397603 | 0.701-1.153 | 31.5199109181157 | 6 | 2.01649612458784E-05 | -0.0229085383193477 | 0.655295878386244 | 96.0582965980136 | 21.7853634201025 | 19.812175094518 | 0.988573538303378 |
| HFpEF_BBJ | GCST90274811 | IL2RB | Weighted_mode | 7 | -0.161625647010551 | 0.121145218195748 | 0.182155367095988 | 0.850759629345423 | 0.671-1.079 | 31.5199109181157 | 6 | 2.01649612458784E-05 | -0.0229085383193477 | 0.655295878386244 | 96.0582965980136 | 21.7853634201025 | 19.812175094518 | 0.988573538303378 |
| HFpEF_BBJ | GCST90274812 | IL33 | Egger | 15 | -0.0151128182365197 | 0.0731065869196669 | 0.836226137682814 | 0.985000807280256 | 0.854-1.137 | 7.42191592499433 | 14 | 0.917222090690672 | 0.000819214441245 | 0.939121410715056 | 95.5613036430372 | 21.3492175758335 | 19.5175861348492 | 0.98569947061312 |
| HFpEF_BBJ | GCST90274812 | IL33 | IVW_FE | 15 | -0.0104253313539047 | 0.0397196143682301 | 0.792956701467159 | 0.989628824053605 | 0.916-1.070 | 7.42191592499433 | 14 | 0.917222090690672 | 0.000819214441245 | 0.939121410715056 | 95.5613036430372 | 21.3492175758335 | 19.5175861348492 | 0.98569947061312 |
| HFpEF_BBJ | GCST90274812 | IL33 | IVW_RE | 15 | -0.0104253313539047 | 0.0397196143682301 | 0.792956701467159 | 0.989628824053605 | 0.916-1.070 | 7.42191592499433 | 14 | 0.917222090690672 | 0.000819214441245 | 0.939121410715056 | 95.5613036430372 | 21.3492175758335 | 19.5175861348492 | 0.98569947061312 |
| HFpEF_BBJ | GCST90274812 | IL33 | Simple_mode | 15 | -0.0426021215863733 | 0.0850574499331464 | 0.616467609720773 | 0.958292598163513 | 0.811-1.132 | 7.42191592499433 | 14 | 0.917222090690672 | 0.000819214441245 | 0.939121410715056 | 95.5613036430372 | 21.3492175758335 | 19.5175861348492 | 0.98569947061312 |
| HFpEF_BBJ | GCST90274812 | IL33 | Weighted_median | 15 | -0.0065762702741433 | 0.0536066565085771 | 0.902363372881 | 0.993445306068022 | 0.894-1.104 | 7.42191592499433 | 14 | 0.917222090690672 | 0.000819214441245 | 0.939121410715056 | 95.5613036430372 | 21.3492175758335 | 19.5175861348492 | 0.98569947061312 |
| HFpEF_BBJ | GCST90274812 | IL33 | Weighted_mode | 15 | -0.010181327222463 | 0.049296320132065 | 0.836374426312439 | 0.989870327037933 | 0.899-1.090 | 7.42191592499433 | 14 | 0.917222090690672 | 0.000819214441245 | 0.939121410715056 | 95.5613036430372 | 21.3492175758335 | 19.5175861348492 | 0.98569947061312 |
| HFpEF_BBJ | GCST90274813 | IL4 | Egger | 13 | 0.233103581434161 | 0.120684434359538 | 0.0534196150098829 | 1.2625122453837 | 0.997-1.599 | 14.7778537944888 | 12 | 0.253810424934779 | -0.0345991833887756 | 0.0048485752841236 | 95.42919007463 | 21.1493336411889 | 19.5722240025637 | 0.924850401657192 |
| HFpEF_BBJ | GCST90274813 | IL4 | IVW_FE | 13 | -0.0621726925687008 | 0.0598083944973586 | 0.298557751801282 | 0.939720590015218 | 0.836-1.057 | 14.7778537944888 | 12 | 0.253810424934779 | -0.0345991833887756 | 0.0048485752841236 | 95.42919007463 | 21.1493336411889 | 19.5722240025637 | 0.924850401657192 |
| HFpEF_BBJ | GCST90274813 | IL4 | IVW_RE | 13 | -0.0621726925687008 | 0.0663708231718443 | 0.348888534835741 | 0.939720590015218 | 0.825-1.070 | 14.7778537944888 | 12 | 0.253810424934779 | -0.0345991833887756 | 0.0048485752841236 | 95.42919007463 | 21.1493336411889 | 19.5722240025637 | 0.924850401657192 |
| HFpEF_BBJ | GCST90274813 | IL4 | Simple_mode | 13 | -0.124380581182849 | 0.152616247284076 | 0.415078537489015 | 0.883043707105155 | 0.655-1.191 | 14.7778537944888 | 12 | 0.253810424934779 | -0.0345991833887756 | 0.0048485752841236 | 95.42919007463 | 21.1493336411889 | 19.5722240025637 | 0.924850401657192 |
| HFpEF_BBJ | GCST90274813 | IL4 | Weighted_median | 13 | 0.0291168774908018 | 0.0850511575216529 | 0.732090929298707 | 1.02954491807013 | 0.871-1.216 | 14.7778537944888 | 12 | 0.253810424934779 | -0.0345991833887756 | 0.0048485752841236 | 95.42919007463 | 21.1493336411889 | 19.5722240025637 | 0.924850401657192 |
| HFpEF_BBJ | GCST90274813 | IL4 | Weighted_mode | 13 | 0.051487811997075 | 0.0797111148883706 | 0.518324596016461 | 1.05283635424137 | 0.901-1.231 | 14.7778537944888 | 12 | 0.253810424934779 | -0.0345991833887756 | 0.0048485752841236 | 95.42919007463 | 21.1493336411889 | 19.5722240025637 | 0.924850401657192 |
| HFpEF_BBJ | GCST90274814 | IL5 | Egger | 12 | -1.99683897494328E-05 | 0.124164634005361 | 0.999871682706238 | 0.999980031809618 | 0.784-1.276 | 4.05516589147369 | 11 | 0.968275390020672 | -0.0134547801371008 | 0.38648194742207 | 95.761700085153 | 21.7205336753793 | 19.5758501112779 | 0.800805524803352 |
| HFpEF_BBJ | GCST90274814 | IL5 | IVW_FE | 12 | -0.0957443048836683 | 0.0565599746907021 | 0.0904949575606557 | 0.908696335581195 | 0.813-1.015 | 4.05516589147369 | 11 | 0.968275390020672 | -0.0134547801371008 | 0.38648194742207 | 95.761700085153 | 21.7205336753793 | 19.5758501112779 | 0.800805524803352 |
| HFpEF_BBJ | GCST90274814 | IL5 | IVW_RE | 12 | -0.0957443048836683 | 0.0565599746907021 | 0.0904949575606557 | 0.908696335581195 | 0.813-1.015 | 4.05516589147369 | 11 | 0.968275390020672 | -0.0134547801371008 | 0.38648194742207 | 95.761700085153 | 21.7205336753793 | 19.5758501112779 | 0.800805524803352 |
| HFpEF_BBJ | GCST90274814 | IL5 | Simple_mode | 12 | -0.0346852197706342 | 0.108752506538146 | 0.749774135804775 | 0.965909417596268 | 0.780-1.195 | 4.05516589147369 | 11 | 0.968275390020672 | -0.0134547801371008 | 0.38648194742207 | 95.761700085153 | 21.7205336753793 | 19.5758501112779 | 0.800805524803352 |
| HFpEF_BBJ | GCST90274814 | IL5 | Weighted_median | 12 | -0.0650484942494915 | 0.0759312738423384 | 0.391624012187333 | 0.937022022095873 | 0.807-1.087 | 4.05516589147369 | 11 | 0.968275390020672 | -0.0134547801371008 | 0.38648194742207 | 95.761700085153 | 21.7205336753793 | 19.5758501112779 | 0.800805524803352 |
| HFpEF_BBJ | GCST90274814 | IL5 | Weighted_mode | 12 | -0.0545008753909248 | 0.0779256850975092 | 0.484304884084805 | 0.946957679899303 | 0.813-1.103 | 4.05516589147369 | 11 | 0.968275390020672 | -0.0134547801371008 | 0.38648194742207 | 95.761700085153 | 21.7205336753793 | 19.5758501112779 | 0.800805524803352 |
| HFpEF_BBJ | GCST90274815 | IL6 | Egger | 8 | -0.0712353866414876 | 0.104289865637894 | 0.494574073541645 | 0.9312426642438 | 0.759-1.142 | 3.88361243698436 | 7 | 0.793081223242122 | -0.0057124735701529 | 0.672767296245592 | 97.560582963416 | 44.3933669777138 | 20.5424149888722 | 0.800805524803352 |
| HFpEF_BBJ | GCST90274815 | IL6 | IVW_FE | 8 | -0.106962326509344 | 0.0609989498766955 | 0.0795143417234113 | 0.898559524226494 | 0.797-1.013 | 3.88361243698436 | 7 | 0.793081223242122 | -0.0057124735701529 | 0.672767296245592 | 97.560582963416 | 44.3933669777138 | 20.5424149888722 | 0.800805524803352 |
| HFpEF_BBJ | GCST90274815 | IL6 | IVW_RE | 8 | -0.106962326509344 | 0.0609989498766955 | 0.0795143417234113 | 0.898559524226494 | 0.797-1.013 | 3.88361243698436 | 7 | 0.793081223242122 | -0.0057124735701529 | 0.672767296245592 | 97.560582963416 | 44.3933669777138 | 20.5424149888722 | 0.800805524803352 |
| HFpEF_BBJ | GCST90274815 | IL6 | Simple_mode | 8 | -0.158140793021524 | 0.120838296607748 | 0.19063679306584 | 0.853729574340147 | 0.674-1.082 | 3.88361243698436 | 7 | 0.793081223242122 | -0.0057124735701529 | 0.672767296245592 | 97.560582963416 | 44.3933669777138 | 20.5424149888722 | 0.800805524803352 |
| HFpEF_BBJ | GCST90274815 | IL6 | Weighted_median | 8 | -0.146815762811117 | 0.0806917221484465 | 0.0688405205659825 | 0.863453042924339 | 0.737-1.011 | 3.88361243698436 | 7 | 0.793081223242122 | -0.0057124735701529 | 0.672767296245592 | 97.560582963416 | 44.3933669777138 | 20.5424149888722 | 0.800805524803352 |
| HFpEF_BBJ | GCST90274815 | IL6 | Weighted_mode | 8 | -0.17196014856094 | 0.0962897008801645 | 0.0741215532858653 | 0.842012727918807 | 0.697-1.017 | 3.88361243698436 | 7 | 0.793081223242122 | -0.0057124735701529 | 0.672767296245592 | 97.560582963416 | 44.3933669777138 | 20.5424149888722 | 0.800805524803352 |
| HFpEF_BBJ | GCST90274816 | IL7 | Egger | 13 | -0.127618459254472 | 0.344685145986957 | 0.711198853311204 | 0.880189143108621 | 0.448-1.730 | 16.7820324250033 | 12 | 0.157982109923286 | 0.0118367319909147 | 0.695633063964283 | 95.5955763895613 | 21.7636307074165 | 19.6410123966942 | 0.988573538303378 |
| HFpEF_BBJ | GCST90274816 | IL7 | IVW_FE | 13 | 0.00152636730344 | 0.0808580293746188 | 0.984939126162072 | 1.00152753279493 | 0.855-1.174 | 16.7820324250033 | 12 | 0.157982109923286 | 0.0118367319909147 | 0.695633063964283 | 95.5955763895613 | 21.7636307074165 | 19.6410123966942 | 0.988573538303378 |
| HFpEF_BBJ | GCST90274816 | IL7 | IVW_RE | 13 | 0.00152636730344 | 0.0956213360866342 | 0.987264210712771 | 1.00152753279493 | 0.830-1.208 | 16.7820324250033 | 12 | 0.157982109923286 | 0.0118367319909147 | 0.695633063964283 | 95.5955763895613 | 21.7636307074165 | 19.6410123966942 | 0.988573538303378 |
| HFpEF_BBJ | GCST90274816 | IL7 | Simple_mode | 13 | 0.0395922330583812 | 0.149632887658944 | 0.791320858840989 | 1.04038645248425 | 0.776-1.395 | 16.7820324250033 | 12 | 0.157982109923286 | 0.0118367319909147 | 0.695633063964283 | 95.5955763895613 | 21.7636307074165 | 19.6410123966942 | 0.988573538303378 |
| HFpEF_BBJ | GCST90274816 | IL7 | Weighted_median | 13 | 0.0298534927679313 | 0.113179790435171 | 0.791956747906159 | 1.03030357597046 | 0.825-1.286 | 16.7820324250033 | 12 | 0.157982109923286 | 0.0118367319909147 | 0.695633063964283 | 95.5955763895613 | 21.7636307074165 | 19.6410123966942 | 0.988573538303378 |
| HFpEF_BBJ | GCST90274816 | IL7 | Weighted_mode | 13 | 0.0342559786482965 | 0.107449421815216 | 0.749870393772999 | 1.0348494721958 | 0.838-1.277 | 16.7820324250033 | 12 | 0.157982109923286 | 0.0118367319909147 | 0.695633063964283 | 95.5955763895613 | 21.7636307074165 | 19.6410123966942 | 0.988573538303378 |
| HFpEF_BBJ | GCST90274833 | KITLG | Egger | 35 | 0.0508531553189526 | 0.0623560562239636 | 0.414769726388895 | 1.05216837660883 | 0.931-1.189 | 27.4614423117059 | 34 | 0.778760748545752 | -0.0079324815451672 | 0.238477875659829 | 97.6004981475872 | 40.4907992862743 | 19.8321777777778 | 0.98569947061312 |
| HFpEF_BBJ | GCST90274833 | KITLG | IVW_FE | 35 | -0.0079970806838087 | 0.0373615613534581 | 0.830511437622227 | 0.992034810896119 | 0.922-1.067 | 27.4614423117059 | 34 | 0.778760748545752 | -0.0079324815451672 | 0.238477875659829 | 97.6004981475872 | 40.4907992862743 | 19.8321777777778 | 0.98569947061312 |
| HFpEF_BBJ | GCST90274833 | KITLG | IVW_RE | 35 | -0.0079970806838087 | 0.0373615613534581 | 0.830511437622227 | 0.992034810896119 | 0.922-1.067 | 27.4614423117059 | 34 | 0.778760748545752 | -0.0079324815451672 | 0.238477875659829 | 97.6004981475872 | 40.4907992862743 | 19.8321777777778 | 0.98569947061312 |
| HFpEF_BBJ | GCST90274833 | KITLG | Simple_mode | 35 | -0.0215636177603429 | 0.103126507245786 | 0.834371195885326 | 0.978667214872334 | 0.800-1.198 | 27.4614423117059 | 34 | 0.778760748545752 | -0.0079324815451672 | 0.238477875659829 | 97.6004981475872 | 40.4907992862743 | 19.8321777777778 | 0.98569947061312 |
| HFpEF_BBJ | GCST90274833 | KITLG | Weighted_median | 35 | 0.0076111445910266 | 0.0609160485750535 | 0.900567236869874 | 1.00764018297705 | 0.894-1.135 | 27.4614423117059 | 34 | 0.778760748545752 | -0.0079324815451672 | 0.238477875659829 | 97.6004981475872 | 40.4907992862743 | 19.8321777777778 | 0.98569947061312 |
| HFpEF_BBJ | GCST90274833 | KITLG | Weighted_mode | 35 | 0.0200023374647216 | 0.0515945970504985 | 0.698250791360916 | 1.02020372471418 | 0.922-1.129 | 27.4614423117059 | 34 | 0.778760748545752 | -0.0079324815451672 | 0.238477875659829 | 97.6004981475872 | 40.4907992862743 | 19.8321777777778 | 0.98569947061312 |
| HFpEF_BBJ | GCST90274819 | LIF | Egger | 15 | -0.0759930107390791 | 0.178461260474552 | 0.670236411964335 | 0.926822684342313 | 0.653-1.315 | 11.2221765948476 | 14 | 0.668500757649792 | 0.0058641161790657 | 0.682583122521927 | 95.2777809398895 | 21.0000221748047 | 19.5636094674556 | 0.98569947061312 |
| HFpEF_BBJ | GCST90274819 | LIF | IVW_FE | 15 | -0.0079225548704366 | 0.0643504192619152 | 0.902015381136476 | 0.992108745852292 | 0.875-1.125 | 11.2221765948476 | 14 | 0.668500757649792 | 0.0058641161790657 | 0.682583122521927 | 95.2777809398895 | 21.0000221748047 | 19.5636094674556 | 0.98569947061312 |
| HFpEF_BBJ | GCST90274819 | LIF | IVW_RE | 15 | -0.0079225548704366 | 0.0643504192619152 | 0.902015381136476 | 0.992108745852292 | 0.875-1.125 | 11.2221765948476 | 14 | 0.668500757649792 | 0.0058641161790657 | 0.682583122521927 | 95.2777809398895 | 21.0000221748047 | 19.5636094674556 | 0.98569947061312 |
| HFpEF_BBJ | GCST90274819 | LIF | Simple_mode | 15 | 0.016469083052512 | 0.161237343781176 | 0.918644071050721 | 1.016605445963 | 0.741-1.394 | 11.2221765948476 | 14 | 0.668500757649792 | 0.0058641161790657 | 0.682583122521927 | 95.2777809398895 | 21.0000221748047 | 19.5636094674556 | 0.98569947061312 |
| HFpEF_BBJ | GCST90274819 | LIF | Weighted_median | 15 | -0.0322773299995989 | 0.0926529427385226 | 0.727563753304875 | 0.96823802339059 | 0.807-1.161 | 11.2221765948476 | 14 | 0.668500757649792 | 0.0058641161790657 | 0.682583122521927 | 95.2777809398895 | 21.0000221748047 | 19.5636094674556 | 0.98569947061312 |

| outcome | gcst | gene | method | n_iv | beta | se | p | OR | OR_95CI | Q | Q_df | Q_p | egger_intercept | egger_intercept_p | I2_GX | mean_F | min_F | FDR |
|---|---|---|---|---|---|---|---|---|---|---|---|---|---|---|---|---|---|---|
| HFpEF_BBJ | GCST90274819 | LIF | Weighted_mode | 15 | -0.0332955108476424 | 0.123257919159853 | 0.787061184609584 | 0.967252683690956 | 0.760-1.232 | 11.2221765948476 | 14 | 0.668500757649792 | 0.0058641161790657 | 0.682583122521927 | 95.2777809398895 | 21.0000221748047 | 19.5636094674556 | 0.98569947061312 |
| HFpEF_BBJ | GCST90274820 | LIFR | Egger | 18 | -0.256503936116379 | 0.0873032719296275 | 0.0033025253784804 | 0.773751948975759 | 0.652-0.918 | 22.7908198182552 | 17 | 0.156185293373419 | 0.0285825730677555 | 0.0028082829947193 | 97.6566260463978 | 40.34341236663 | 19.571776 | 0.924850401657192 |
| HFpEF_BBJ | GCST90274820 | LIFR | IVW_FE | 18 | -0.0340848420073847 | 0.0456163565619161 | 0.454938869794999 | 0.966489502249445 | 0.884-1.057 | 22.7908198182552 | 17 | 0.156185293373419 | 0.0285825730677555 | 0.0028082829947193 | 97.6566260463978 | 40.34341236663 | 19.571776 | 0.924850401657192 |
| HFpEF_BBJ | GCST90274820 | LIFR | IVW_RE | 18 | -0.0340848420073847 | 0.0528172892153679 | 0.51871015681148 | 0.966489502249445 | 0.871-1.072 | 22.7908198182552 | 17 | 0.156185293373419 | 0.0285825730677555 | 0.0028082829947193 | 97.6566260463978 | 40.34341236663 | 19.571776 | 0.924850401657192 |
| HFpEF_BBJ | GCST90274820 | LIFR | Simple_mode | 18 | 0.0645089704470552 | 0.140669417053185 | 0.646531772073673 | 1.06663514639584 | 0.810-1.405 | 22.7908198182552 | 17 | 0.156185293373419 | 0.0285825730677555 | 0.0028082829947193 | 97.6566260463978 | 40.34341236663 | 19.571776 | 0.924850401657192 |
| HFpEF_BBJ | GCST90274820 | LIFR | Weighted_median | 18 | -0.0965439025035312 | 0.0657576578897052 | 0.142056060841625 | 0.907970034567064 | 0.798-1.033 | 22.7908198182552 | 17 | 0.156185293373419 | 0.0285825730677555 | 0.0028082829947193 | 97.6566260463978 | 40.34341236663 | 19.571776 | 0.924850401657192 |
| HFpEF_BBJ | GCST90274820 | LIFR | Weighted_mode | 18 | -0.169621823956446 | 0.0617784216012946 | 0.0060391448939516 | 0.843983930755672 | 0.748-0.953 | 22.7908198182552 | 17 | 0.156185293373419 | 0.0285825730677555 | 0.0028082829947193 | 97.6566260463978 | 40.34341236663 | 19.571776 | 0.924850401657192 |
| HFpEF_BBJ | GCST90274840 | LTA | Egger | 12 | 0.0300720430256356 | 0.0493270006571752 | 0.542095871034794 | 1.03052877369012 | 0.936-1.135 | 7.57991851564831 | 11 | 0.75036630914137 | 0.0018290472576881 | 0.840735980325879 | 99.6576670984148 | 271.424560966921 | 19.69140625 | 0.924850401657192 |
| HFpEF_BBJ | GCST90274840 | LTA | IVW_FE | 12 | 0.0364806703718533 | 0.0376310702510481 | 0.332330929568561 | 1.03715425601789 | 0.963-1.117 | 7.57991851564831 | 11 | 0.75036630914137 | 0.0018290472576881 | 0.840735980325879 | 99.6576670984148 | 271.424560966921 | 19.69140625 | 0.924850401657192 |
| HFpEF_BBJ | GCST90274840 | LTA | IVW_RE | 12 | 0.0364806703718533 | 0.0376310702510481 | 0.332330929568561 | 1.03715425601789 | 0.963-1.117 | 7.57991851564831 | 11 | 0.75036630914137 | 0.0018290472576881 | 0.840735980325879 | 99.6576670984148 | 271.424560966921 | 19.69140625 | 0.924850401657192 |
| HFpEF_BBJ | GCST90274840 | LTA | Simple_mode | 12 | -0.0687091256669731 | 0.103231673359076 | 0.505678425955433 | 0.933598200340989 | 0.763-1.143 | 7.57991851564831 | 11 | 0.75036630914137 | 0.0018290472576881 | 0.840735980325879 | 99.6576670984148 | 271.424560966921 | 19.69140625 | 0.924850401657192 |
| HFpEF_BBJ | GCST90274840 | LTA | Weighted_median | 12 | 0.0292055907085459 | 0.0441802594218575 | 0.508576907264134 | 1.02963625636402 | 0.944-1.123 | 7.57991851564831 | 11 | 0.75036630914137 | 0.0018290472576881 | 0.840735980325879 | 99.6576670984148 | 271.424560966921 | 19.69140625 | 0.924850401657192 |
| HFpEF_BBJ | GCST90274840 | LTA | Weighted_mode | 12 | 0.0348510505789011 | 0.0470838680416378 | 0.459184169543789 | 1.03546546533104 | 0.944-1.136 | 7.57991851564831 | 11 | 0.75036630914137 | 0.0018290472576881 | 0.840735980325879 | 99.6576670984148 | 271.424560966921 | 19.69140625 | 0.924850401657192 |
| HFpEF_BBJ | GCST90274826 | MMP1 | Egger | 15 | 0.0303842128529167 | 0.104419259354893 | 0.771064442050903 | 1.03085052389715 | 0.840-1.265 | 11.593273774706 | 14 | 0.638929470318487 | -0.0148620318527363 | 0.16921147614513 | 96.5327627844193 | 28.6213074855555 | 19.8795296511957 | 0.800805524803352 |
| HFpEF_BBJ | GCST90274826 | MMP1 | IVW_FE | 15 | -0.0915734117291513 | 0.0550760062363503 | 0.0963778252865039 | 0.912494325906801 | 0.819-1.017 | 11.593273774706 | 14 | 0.638929470318487 | -0.0148620318527363 | 0.16921147614513 | 96.5327627844193 | 28.6213074855555 | 19.8795296511957 | 0.800805524803352 |
| HFpEF_BBJ | GCST90274826 | MMP1 | IVW_RE | 15 | -0.0915734117291513 | 0.0550760062363503 | 0.0963778252865039 | 0.912494325906801 | 0.819-1.017 | 11.593273774706 | 14 | 0.638929470318487 | -0.0148620318527363 | 0.16921147614513 | 96.5327627844193 | 28.6213074855555 | 19.8795296511957 | 0.800805524803352 |
| HFpEF_BBJ | GCST90274826 | MMP1 | Simple_mode | 15 | -0.127734448153577 | 0.122507524224323 | 0.297102942319634 | 0.880087056859458 | 0.692-1.119 | 11.593273774706 | 14 | 0.638929470318487 | -0.0148620318527363 | 0.16921147614513 | 96.5327627844193 | 28.6213074855555 | 19.8795296511957 | 0.800805524803352 |
| HFpEF_BBJ | GCST90274826 | MMP1 | Weighted_median | 15 | -0.0605568680680823 | 0.0814824837306714 | 0.457367392398185 | 0.941240240982296 | 0.802-1.104 | 11.593273774706 | 14 | 0.638929470318487 | -0.0148620318527363 | 0.16921147614513 | 96.5327627844193 | 28.6213074855555 | 19.8795296511957 | 0.800805524803352 |
| HFpEF_BBJ | GCST90274826 | MMP1 | Weighted_mode | 15 | -0.0500908140997684 | 0.0740503972292462 | 0.49875992770522 | 0.951143043379226 | 0.823-1.100 | 11.593273774706 | 14 | 0.638929470318487 | -0.0148620318527363 | 0.16921147614513 | 96.5327627844193 | 28.6213074855555 | 19.8795296511957 | 0.800805524803352 |
| HFpEF_BBJ | GCST90274827 | MMP10 | Egger | 9 | -1.11474353713163 | 0.494424459908119 | 0.0241566495428869 | 0.327999387777539 | 0.124-0.864 | 11.4882996622646 | 8 | 0.175535985802319 | 0.0808947246067103 | 0.024416973721396 | 95.8004665290395 | 21.1666814677173 | 19.6410123966942 | 0.98569947061312 |
| HFpEF_BBJ | GCST90274827 | MMP10 | IVW_FE | 9 | -0.0353545345621882 | 0.120080058557874 | 0.768433399201402 | 0.965263136442664 | 0.763-1.221 | 11.4882996622646 | 8 | 0.175535985802319 | 0.0808947246067103 | 0.024416973721396 | 95.8004665290395 | 21.1666814677173 | 19.6410123966942 | 0.98569947061312 |
| HFpEF_BBJ | GCST90274827 | MMP10 | IVW_RE | 9 | -0.0353545345621882 | 0.143897674398431 | 0.805920519457018 | 0.965263136442664 | 0.728-1.280 | 11.4882996622646 | 8 | 0.175535985802319 | 0.0808947246067103 | 0.024416973721396 | 95.8004665290395 | 21.1666814677173 | 19.6410123966942 | 0.98569947061312 |
| HFpEF_BBJ | GCST90274827 | MMP10 | Simple_mode | 9 | 0.197227893666625 | 0.258517410811039 | 0.445511590857711 | 1.21802158848485 | 0.734-2.022 | 11.4882996622646 | 8 | 0.175535985802319 | 0.0808947246067103 | 0.024416973721396 | 95.8004665290395 | 21.1666814677173 | 19.6410123966942 | 0.98569947061312 |
| HFpEF_BBJ | GCST90274827 | MMP10 | Weighted_median | 9 | -0.085494542606682 | 0.168223977722368 | 0.61130009747741 | 0.918058153244919 | 0.660-1.277 | 11.4882996622646 | 8 | 0.175535985802319 | 0.0808947246067103 | 0.024416973721396 | 95.8004665290395 | 21.1666814677173 | 19.6410123966942 | 0.98569947061312 |
| HFpEF_BBJ | GCST90274827 | MMP10 | Weighted_mode | 9 | -0.0554906949052887 | 0.217812754274807 | 0.798905926579162 | 0.946020826442868 | 0.617-1.450 | 11.4882996622646 | 8 | 0.175535985802319 | 0.0808947246067103 | 0.024416973721396 | 95.8004665290395 | 21.1666814677173 | 19.6410123966942 | 0.98569947061312 |
| HFpEF_BBJ | GCST90274762 | NGF | Egger | 21 | 0.14217114909445 | 0.0995120028848287 | 0.153095243947407 | 1.15277392786829 | 0.949-1.401 | 14.6603965459394 | 20 | 0.79549882625878 | -0.0098719795343894 | 0.391243376344865 | 95.9125594213494 | 24.1654528216865 | 20.3156507917619 | 0.811351418389572 |
| HFpEF_BBJ | GCST90274762 | NGF | IVW_FE | 21 | 0.066971039813777 | 0.0470049024597824 | 0.154224527812951 | 1.06926451162683 | 0.975-1.172 | 14.6603965459394 | 20 | 0.79549882625878 | -0.0098719795343894 | 0.391243376344865 | 95.9125594213494 | 24.1654528216865 | 20.3156507917619 | 0.811351418389572 |
| HFpEF_BBJ | GCST90274762 | NGF | IVW_RE | 21 | 0.066971039813777 | 0.0470049024597824 | 0.154224527812951 | 1.06926451162683 | 0.975-1.172 | 14.6603965459394 | 20 | 0.79549882625878 | -0.0098719795343894 | 0.391243376344865 | 95.9125594213494 | 24.1654528216865 | 20.3156507917619 | 0.811351418389572 |
| HFpEF_BBJ | GCST90274762 | NGF | Simple_mode | 21 | 0.187052149186739 | 0.110062541066022 | 0.0892235424796251 | 1.20569015917175 | 0.972-1.496 | 14.6603965459394 | 20 | 0.79549882625878 | -0.0098719795343894 | 0.391243376344865 | 95.9125594213494 | 24.1654528216865 | 20.3156507917619 | 0.811351418389572 |
| HFpEF_BBJ | GCST90274762 | NGF | Weighted_median | 21 | 0.0809796409540364 | 0.0688903385353214 | 0.239800262598791 | 1.08434882003456 | 0.947-1.241 | 14.6603965459394 | 20 | 0.79549882625878 | -0.0098719795343894 | 0.391243376344865 | 95.9125594213494 | 24.1654528216865 | 20.3156507917619 | 0.811351418389572 |
| HFpEF_BBJ | GCST90274762 | NGF | Weighted_mode | 21 | 0.149422838550347 | 0.0887856678661115 | 0.0923825931591072 | 1.16116387026767 | 0.976-1.382 | 14.6603965459394 | 20 | 0.79549882625878 | -0.0098719795343894 | 0.391243376344865 | 95.9125594213494 | 24.1654528216865 | 20.3156507917619 | 0.811351418389572 |
| HFpEF_BBJ | GCST90274828 | NRTN | Egger | 10 | -0.126277986179447 | 0.849289244920336 | 0.881800883374981 | 0.881369804101232 | 0.167-4.657 | 15.7235662165927 | 9 | 0.0728835067151453 | 0.0045418385144464 | 0.939516702830923 | 95.4410497695943 | 21.3728873404968 | 19.5253515625 | 0.936225733361036 |
| HFpEF_BBJ | GCST90274828 | NRTN | IVW_FE | 10 | -0.0627942689010176 | 0.104109762946729 | 0.54640593313017 | 0.939136663433746 | 0.766-1.152 | 15.7235662165927 | 9 | 0.0728835067151453 | 0.0045418385144464 | 0.939516702830923 | 95.4410497695943 | 21.3728873404968 | 19.5253515625 | 0.936225733361036 |
| HFpEF_BBJ | GCST90274828 | NRTN | IVW_RE | 10 | -0.0627942689010176 | 0.137608648608446 | 0.648156276942256 | 0.939136663433746 | 0.717-1.230 | 15.7235662165927 | 9 | 0.0728835067151453 | 0.0045418385144464 | 0.939516702830923 | 95.4410497695943 | 21.3728873404968 | 19.5253515625 | 0.936225733361036 |
| HFpEF_BBJ | GCST90274828 | NRTN | Simple_mode | 10 | 0.171744071036366 | 0.257901888363526 | 0.505457166271187 | 1.18737391094984 | 0.716-1.968 | 15.7235662165927 | 9 | 0.0728835067151453 | 0.0045418385144464 | 0.939516702830923 | 95.4410497695943 | 21.3728873404968 | 19.5253515625 | 0.936225733361036 |
| HFpEF_BBJ | GCST90274828 | NRTN | Weighted_median | 10 | 0.0403670007413998 | 0.154177711820768 | 0.793459257712881 | 1.04119282261991 | 0.770-1.409 | 15.7235662165927 | 9 | 0.0728835067151453 | 0.0045418385144464 | 0.939516702830923 | 95.4410497695943 | 21.3728873404968 | 19.5253515625 | 0.936225733361036 |
| HFpEF_BBJ | GCST90274828 | NRTN | Weighted_mode | 10 | 0.111252278998897 | 0.233798985734374 | 0.634184196587268 | 1.11767683768405 | 0.707-1.767 | 15.7235662165927 | 9 | 0.0728835067151453 | 0.0045418385144464 | 0.939516702830923 | 95.4410497695943 | 21.3728873404968 | 19.5253515625 | 0.936225733361036 |
| HFpEF_BBJ | GCST90274829 | NTF3 | Egger | 18 | -0.236439203764994 | 0.2254659779126 | 0.294330441362906 | 0.789433875450467 | 0.507-1.228 | 18.9713705970313 | 17 | 0.330177941388085 | 0.0077521369279415 | 0.672959405256747 | 95.8076330060263 | 22.9093724572618 | 19.5347321110716 | 0.800805524803352 |
| HFpEF_BBJ | GCST90274829 | NTF3 | IVW_FE | 18 | -0.146752191114737 | 0.069632312288476 | 0.0350716590988191 | 0.863507935843822 | 0.753-0.990 | 18.9713705970313 | 17 | 0.330177941388085 | 0.0077521369279415 | 0.672959405256747 | 95.8076330060263 | 22.9093724572618 | 19.5347321110716 | 0.800805524803352 |
| HFpEF_BBJ | GCST90274829 | NTF3 | IVW_RE | 18 | -0.146752191114737 | 0.0735589820037322 | 0.0460398819041146 | 0.863507935843822 | 0.748-0.997 | 18.9713705970313 | 17 | 0.330177941388085 | 0.0077521369279415 | 0.672959405256747 | 95.8076330060263 | 22.9093724572618 | 19.5347321110716 | 0.800805524803352 |
| HFpEF_BBJ | GCST90274829 | NTF3 | Simple_mode | 18 | -0.0924994960195288 | 0.159150730275381 | 0.561101045602568 | 0.911649670417976 | 0.667-1.245 | 18.9713705970313 | 17 | 0.330177941388085 | 0.0077521369279415 | 0.672959405256747 | 95.8076330060263 | 22.9093724572618 | 19.5347321110716 | 0.800805524803352 |
| HFpEF_BBJ | GCST90274829 | NTF3 | Weighted_median | 18 | -0.147061286329596 | 0.0993672784635146 | 0.138879385732458 | 0.86324107091832 | 0.710-1.049 | 18.9713705970313 | 17 | 0.330177941388085 | 0.0077521369279415 | 0.672959405256747 | 95.8076330060263 | 22.9093724572618 | 19.5347321110716 | 0.800805524803352 |
| HFpEF_BBJ | GCST90274829 | NTF3 | Weighted_mode | 18 | -0.108991052179114 | 0.142169300530602 | 0.443302364606489 | 0.896738441317292 | 0.679-1.185 | 18.9713705970313 | 17 | 0.330177941388085 | 0.0077521369279415 | 0.672959405256747 | 95.8076330060263 | 22.9093724572618 | 19.5347321110716 | 0.800805524803352 |
| HFpEF_BBJ | GCST90274831 | OSM | Egger | 16 | -0.0996201377376769 | 0.111433440784285 | 0.371328413118722 | 0.905181196914787 | 0.728-1.126 | 15.9426805108566 | 15 | 0.385871367292453 | 0.0084344644161901 | 0.496589018102925 | 96.7844286136943 | 29.1826768557312 | 20.1197752572989 | 0.924850401657192 |
| HFpEF_BBJ | GCST90274831 | OSM | IVW_FE | 16 | -0.0343377963769729 | 0.0538538693296855 | 0.523727212651792 | 0.96624505542494 | 0.869-1.074 | 15.9426805108566 | 15 | 0.385871367292453 | 0.0084344644161901 | 0.496589018102925 | 96.7844286136943 | 29.1826768557312 | 20.1197752572989 | 0.924850401657192 |
| HFpEF_BBJ | GCST90274831 | OSM | IVW_RE | 16 | -0.0343377963769729 | 0.0555203191853991 | 0.536263851419598 | 0.96624505542494 | 0.867-1.077 | 15.9426805108566 | 15 | 0.385871367292453 | 0.0084344644161901 | 0.496589018102925 | 96.7844286136943 | 29.1826768557312 | 20.1197752572989 | 0.924850401657192 |
| HFpEF_BBJ | GCST90274831 | OSM | Simple_mode | 16 | -0.0093355403892177 | 0.106910819611654 | 0.930416505605408 | 0.990707900481527 | 0.803-1.222 | 15.9426805108566 | 15 | 0.385871367292453 | 0.0084344644161901 | 0.496589018102925 | 96.7844286136943 | 29.1826768557312 | 20.1197752572989 | 0.924850401657192 |
| HFpEF_BBJ | GCST90274831 | OSM | Weighted_median | 16 | -0.0605501086072214 | 0.0761260046567771 | 0.426384797745524 | 0.941246603280369 | 0.811-1.093 | 15.9426805108566 | 15 | 0.385871367292453 | 0.0084344644161901 | 0.496589018102925 | 96.7844286136943 | 29.1826768557312 | 20.1197752572989 | 0.924850401657192 |
| HFpEF_BBJ | GCST90274831 | OSM | Weighted_mode | 16 | -0.0218640372599867 | 0.0842462342456046 | 0.795229890314558 | 0.978373248316178 | 0.829-1.154 | 15.9426805108566 | 15 | 0.385871367292453 | 0.0084344644161901 | 0.496589018102925 | 96.7844286136943 | 29.1826768557312 | 20.1197752572989 | 0.924850401657192 |
| HFpEF_BBJ | GCST90274847 | PLAU | Egger | 24 | 0.04557881779612 | 0.0914305960265452 | 0.618126538827451 | 1.04663349470846 | 0.875-1.252 | 31.7079650489246 | 23 | 0.106370817152909 | 0.0016525026757735 | 0.866302344372692 | 95.5353603097507 | 28.4248400657454 | 19.6020421436004 | 0.816069744977924 |
| HFpEF_BBJ | GCST90274847 | PLAU | IVW_FE | 24 | 0.0587332315336736 | 0.0395771629693691 | 0.137804083049889 | 1.06049229709797 | 0.981-1.146 | 31.7079650489246 | 23 | 0.106370817152909 | 0.0016525026757735 | 0.866302344372692 | 95.5353603097507 | 28.4248400657454 | 19.6020421436004 | 0.816069744977924 |
| HFpEF_BBJ | GCST90274847 | PLAU | IVW_RE | 24 | 0.0587332315336736 | 0.0464691711918238 | 0.206259386093321 | 1.06049229709797 | 0.968-1.162 | 31.7079650489246 | 23 | 0.106370817152909 | 0.0016525026757735 | 0.866302344372692 | 95.5353603097507 | 28.4248400657454 | 19.6020421436004 | 0.816069744977924 |
| HFpEF_BBJ | GCST90274847 | PLAU | Simple_mode | 24 | 0.0412319763319206 | 0.114563375230047 | 0.718917885545832 | 1.0420938186101 | 0.833-1.304 | 31.7079650489246 | 23 | 0.106370817152909 | 0.0016525026757735 | 0.866302344372692 | 95.5353603097507 | 28.4248400657454 | 19.6020421436004 | 0.816069744977924 |
| HFpEF_BBJ | GCST90274847 | PLAU | Weighted_median | 24 | 0.113118130775862 | 0.0641517677356007 | 0.0778516954958967 | 1.11976420374998 | 0.987-1.270 | 31.7079650489246 | 23 | 0.106370817152909 | 0.0016525026757735 | 0.866302344372692 | 95.5353603097507 | 28.4248400657454 | 19.6020421436004 | 0.816069744977924 |
| HFpEF_BBJ | GCST90274847 | PLAU | Weighted_mode | 24 | 0.0993278091340282 | 0.0637266165724542 | 0.119078059459533 | 1.10442828190377 | 0.975-1.251 | 31.7079650489246 | 23 | 0.106370817152909 | 0.0016525026757735 | 0.866302344372692 | 95.5353603097507 | 28.4248400657454 | 19.6020421436004 | 0.816069744977924 |
| HFpEF_BBJ | GCST90274786 | S100A12 | Egger | 13 | 0.0046504582635248 | 0.100022304102043 | 0.96291634684087 | 1.00466128842645 | 0.826-1.222 | 12.0222600156192 | 12 | 0.443893566767099 | 0.007783482404487 | 0.51813390913856 | 97.3714699603317 | 35.2137206320121 | 19.9511111111111 | 0.906129763426584 |
| HFpEF_BBJ | GCST90274786 | S100A12 | IVW_FE | 13 | 0.0588301829618568 | 0.0531564768533504 | 0.268408115193136 | 1.060595118325 | 0.956-1.177 | 12.0222600156192 | 12 | 0.443893566767099 | 0.007783482404487 | 0.51813390913856 | 97.3714699603317 | 35.2137206320121 | 19.9511111111111 | 0.906129763426584 |
| HFpEF_BBJ | GCST90274786 | S100A12 | IVW_RE | 13 | 0.0588301829618568 | 0.0532057566772803 | 0.268851688049646 | 1.060595118325 | 0.956-1.177 | 12.0222600156192 | 12 | 0.443893566767099 | 0.007783482404487 | 0.51813390913856 | 97.3714699603317 | 35.2137206320121 | 19.9511111111111 | 0.906129763426584 |
| HFpEF_BBJ | GCST90274786 | S100A12 | Simple_mode | 13 | -0.0001049993459934 | 0.113367686746735 | 0.999261012132389 | 0.999895006166245 | 0.801-1.249 | 12.0222600156192 | 12 | 0.443893566767099 | 0.007783482404487 | 0.51813390913856 | 97.3714699603317 | 35.2137206320121 | 19.9511111111111 | 0.906129763426584 |
| HFpEF_BBJ | GCST90274786 | S100A12 | Weighted_median | 13 | 0.0564994969122284 | 0.0748238204921353 | 0.45018874215651 | 1.0581260824698 | 0.914-1.225 | 12.0222600156192 | 12 | 0.443893566767099 | 0.007783482404487 | 0.51813390913856 | 97.3714699603317 | 35.2137206320121 | 19.9511111111111 | 0.906129763426584 |
| HFpEF_BBJ | GCST90274786 | S100A12 | Weighted_mode | 13 | 0.0518106161037922 | 0.0671279962997933 | 0.440222050472452 | 1.05317626900021 | 0.923-1.201 | 12.0222600156192 | 12 | 0.443893566767099 | 0.007783482404487 | 0.51813390913856 | 97.3714699603317 | 35.2137206320121 | 19.9511111111111 | 0.906129763426584 |
| HFpEF_BBJ | GCST90274834 | SIRT2 | Egger | 8 | -0.534924860549505 | 0.48568893237574 | 0.27073418667936 | 0.585713298666794 | 0.226-1.517 | 7.41022276581273 | 7 | 0.387451775693113 | 0.052600079751664 | 0.137366938172653 | 95.1318386085037 | 21.5219189631845 | 19.5758501112779 | 0.800805524803352 |
| HFpEF_BBJ | GCST90274834 | SIRT2 | IVW_FE | 8 | 0.172029804980326 | 0.0972667982626716 | 0.076954220131683 | 1.18771323245589 | 0.982-1.437 | 7.41022276581273 | 7 | 0.387451775693113 | 0.052600079751664 | 0.137366938172653 | 95.1318386085037 | 21.5219189631845 | 19.5758501112779 | 0.800805524803352 |
| HFpEF_BBJ | GCST90274834 | SIRT2 | IVW_RE | 8 | 0.172029804980326 | 0.100076298162626 | 0.0856168310923115 | 1.18771323245589 | 0.976-1.445 | 7.41022276581273 | 7 | 0.387451775693113 | 0.052600079751664 | 0.137366938172653 | 95.1318386085037 | 21.5219189631845 | 19.5758501112779 | 0.800805524803352 |
| HFpEF_BBJ | GCST90274834 | SIRT2 | Simple_mode | 8 | 0.293310421794588 | 0.218297243219278 | 0.179068512636146 | 1.34085895767858 | 0.874-2.057 | 7.41022276581273 | 7 | 0.387451775693113 | 0.052600079751664 | 0.137366938172653 | 95.1318386085037 | 21.5219189631845 | 19.5758501112779 | 0.800805524803352 |
| HFpEF_BBJ | GCST90274834 | SIRT2 | Weighted_median | 8 | 0.133635790820924 | 0.133937776060418 | 0.31840286530481 | 1.14297646130981 | 0.879-1.486 | 7.41022276581273 | 7 | 0.387451775693113 | 0.052600079751664 | 0.137366938172653 | 95.1318386085037 | 21.5219189631845 | 19.5758501112779 | 0.800805524803352 |
| HFpEF_BBJ | GCST90274834 | SIRT2 | Weighted_mode | 8 | 0.0497688968375827 | 0.212527553114738 | 0.814848183508596 | 1.05102817237243 | 0.693-1.594 | 7.41022276581273 | 7 | 0.387451775693113 | 0.052600079751664 | 0.137366938172653 | 95.1318386085037 | 21.5219189631845 | 19.5758501112779 | 0.800805524803352 |
| HFpEF_BBJ | GCST90274835 | SLAMF1 | Egger | 19 | -0.0138788316504822 | 0.115309251836442 | 0.904196533077404 | 0.986217035313884 | 0.787-1.236 | 15.7621759739775 | 18 | 0.609140931922403 | 0.0081217813700067 | 0.42181967227116 | 97.2912775488005 | 35.0130417308387 | 19.8092429981635 | 0.811351418389572 |
| HFpEF_BBJ | GCST90274835 | SLAMF1 | IVW_FE | 19 | 0.0684122237788084 | 0.0529262308305766 | 0.196150892357918 | 1.07080662946619 | 0.965-1.188 | 15.7621759739775 | 18 | 0.609140931922403 | 0.0081217813700067 | 0.42181967227116 | 97.2912775488005 | 35.0130417308387 | 19.8092429981635 | 0.811351418389572 |
| HFpEF_BBJ | GCST90274835 | SLAMF1 | IVW_RE | 19 | 0.0684122237788084 | 0.0529262308305766 | 0.196150892357918 | 1.07080662946619 | 0.965-1.188 | 15.7621759739775 | 18 | 0.609140931922403 | 0.0081217813700067 | 0.42181967227116 | 97.2912775488005 | 35.0130417308387 | 19.8092429981635 | 0.811351418389572 |
| HFpEF_BBJ | GCST90274835 | SLAMF1 | Simple_mode | 19 | 0.150469822673145 | 0.133663213819077 | 0.260276232457685 | 1.16238022704582 | 0.894-1.511 | 15.7621759739775 | 18 | 0.609140931922403 | 0.0081217813700067 | 0.42181967227116 | 97.2912775488005 | 35.0130417308387 | 19.8092429981635 | 0.811351418389572 |
| HFpEF_BBJ | GCST90274835 | SLAMF1 | Weighted_median | 19 | 0.0677242056076153 | 0.0734946528950793 | 0.356797372835762 | 1.07007014843251 | 0.927-1.236 | 15.7621759739775 | 18 | 0.609140931922403 | 0.0081217813700067 | 0.42181967227116 | 97.2912775488005 | 35.0130417308387 | 19.8092429981635 | 0.811351418389572 |
| HFpEF_BBJ | GCST90274835 | SLAMF1 | Weighted_mode | 19 | 0.0461689603772887 | 0.0802849961879108 | 0.565248440782153 | 1.04725133999104 | 0.895-1.226 | 15.7621759739775 | 18 | 0.609140931922403 | 0.0081217813700067 | 0.42181967227116 | 97.2912775488005 | 35.0130417308387 | 19.8092429981635 | 0.811351418389572 |
| HFpEF_BBJ | GCST90274837 | STAMBP | Egger | 9 | -0.336612893404728 | 0.161091139617464 | 0.0366555056716991 | 0.714185252220133 | 0.521-0.979 | 11.2811755622003 | 8 | 0.186270677142805 | 0.0373838184132101 | 0.0212885611158964 | 95.722202665306 | 22.381592509519 | 19.8739001223705 | 0.988573538303378 |
| HFpEF_BBJ | GCST90274837 | STAMBP | IVW_FE | 9 | -0.0030676902250366 | 0.0705071970734228 | 0.96529587416115 | 0.996937010328779 | 0.868-1.145 | 11.2811755622003 | 8 | 0.186270677142805 | 0.0373838184132101 | 0.0212885611158964 | 95.722202665306 | 22.381592509519 | 19.8739001223705 | 0.988573538303378 |
| HFpEF_BBJ | GCST90274837 | STAMBP | IVW_RE | 9 | -0.0030676902250366 | 0.0837270202926228 | 0.970772695200256 | 0.996937010328779 | 0.846-1.175 | 11.2811755622003 | 8 | 0.186270677142805 | 0.0373838184132101 | 0.0212885611158964 | 95.722202665306 | 22.381592509519 | 19.8739001223705 | 0.988573538303378 |
| HFpEF_BBJ | GCST90274837 | STAMBP | Simple_mode | 9 | -0.0310569504016869 | 0.173851552041693 | 0.858219891211455 | 0.969420362624857 | 0.689-1.363 | 11.2811755622003 | 8 | 0.186270677142805 | 0.0373838184132101 | 0.0212885611158964 | 95.722202665306 | 22.381592509519 | 19.8739001223705 | 0.988573538303378 |
| HFpEF_BBJ | GCST90274837 | STAMBP | Weighted_median | 9 | -0.0434192298241016 | 0.104466910771623 | 0.677683238832803 | 0.957509889209915 | 0.780-1.175 | 11.2811755622003 | 8 | 0.186270677142805 | 0.0373838184132101 | 0.0212885611158964 | 95.722202665306 | 22.381592509519 | 19.8739001223705 | 0.988573538303378 |
| HFpEF_BBJ | GCST90274837 | STAMBP | Weighted_mode | 9 | -0.0511996579309958 | 0.133953466470189 | 0.702298387633877 | 0.950088958798555 | 0.731-1.235 | 11.2811755622003 | 8 | 0.186270677142805 | 0.0373838184132101 | 0.0212885611158964 | 95.722202665306 | 22.381592509519 | 19.8739001223705 | 0.988573538303378 |

| outcome | gcst | gene | method | n_iv | beta | se | p | OR | OR_95CI | Q | Q_df | Q_p | egger_intercept | egger_intercept_p | I2_GX | mean_F | min_F | FDR |
|---|---|---|---|---|---|---|---|---|---|---|---|---|---|---|---|---|---|---|
| HFpEF_BBJ | GCST90274836 | SULT1A1 | Egger | 20 | 0.0885343171317206 | 0.132768430824313 | 0.504879070627613 | 1.09257174589566 | 0.842-1.417 | 30.7184322450654 | 19 | 0.0433378163459584 | -0.0196757120952498 | 0.198265197661567 | 97.0377653593448 | 38.2145015974801 | 19.8514569227817 | 0.811351418389572 |
| HFpEF_BBJ | GCST90274836 | SULT1A1 | IVW_FE | 20 | -0.0687380509839635 | 0.0414335947949931 | 0.0971171675783249 | 0.933571196107657 | 0.861-1.013 | 30.7184322450654 | 19 | 0.0433378163459584 | -0.0196757120952498 | 0.198265197661567 | 97.0377653593448 | 38.2145015974801 | 19.8514569227817 | 0.811351418389572 |
| HFpEF_BBJ | GCST90274836 | SULT1A1 | IVW_RE | 20 | -0.0687380509839635 | 0.0526835871261065 | 0.191983545713188 | 0.933571196107657 | 0.842-1.035 | 30.7184322450654 | 19 | 0.0433378163459584 | -0.0196757120952498 | 0.198265197661567 | 97.0377653593448 | 38.2145015974801 | 19.8514569227817 | 0.811351418389572 |
| HFpEF_BBJ | GCST90274836 | SULT1A1 | Simple_mode | 20 | -0.0249887763983555 | 0.0872705860497558 | 0.77462020979172 | 0.975320858579695 | 0.822-1.157 | 30.7184322450654 | 19 | 0.0433378163459584 | -0.0196757120952498 | 0.198265197661567 | 97.0377653593448 | 38.2145015974801 | 19.8514569227817 | 0.811351418389572 |
| HFpEF_BBJ | GCST90274836 | SULT1A1 | Weighted_median | 20 | -0.0753784979323498 | 0.0575091739856073 | 0.189951947710448 | 0.927392403783427 | 0.829-1.038 | 30.7184322450654 | 19 | 0.0433378163459584 | -0.0196757120952498 | 0.198265197661567 | 97.0377653593448 | 38.2145015974801 | 19.8514569227817 | 0.811351418389572 |
| HFpEF_BBJ | GCST90274836 | SULT1A1 | Weighted_mode | 20 | -0.0454518739740429 | 0.0638826157071889 | 0.476780337809501 | 0.955565589039714 | 0.843-1.083 | 30.7184322450654 | 19 | 0.0433378163459584 | -0.0196757120952498 | 0.198265197661567 | 97.0377653593448 | 38.2145015974801 | 19.8514569227817 | 0.811351418389572 |
| HFpEF_BBJ | GCST90274838 | TGFA | Egger | 14 | -0.191382400249761 | 0.178964460088257 | 0.284894987526967 | 0.825816735238114 | 0.581-1.173 | 12.2771464087321 | 13 | 0.505059362283095 | 0.0106046878200455 | 0.553170739830937 | 95.832949010559 | 22.2985218943405 | 19.855936 | 0.811351418389572 |
| HFpEF_BBJ | GCST90274838 | TGFA | IVW_FE | 14 | -0.0932326169092401 | 0.0680796715029893 | 0.17085447482441 | 0.910981565931096 | 0.797-1.041 | 12.2771464087321 | 13 | 0.505059362283095 | 0.0106046878200455 | 0.553170739830937 | 95.832949010559 | 22.2985218943405 | 19.855936 | 0.811351418389572 |
| HFpEF_BBJ | GCST90274838 | TGFA | IVW_RE | 14 | -0.0932326169092401 | 0.0680796715029893 | 0.17085447482441 | 0.910981565931096 | 0.797-1.041 | 12.2771464087321 | 13 | 0.505059362283095 | 0.0106046878200455 | 0.553170739830937 | 95.832949010559 | 22.2985218943405 | 19.855936 | 0.811351418389572 |
| HFpEF_BBJ | GCST90274838 | TGFA | Simple_mode | 14 | -0.0530475408689472 | 0.153691277358591 | 0.729976731683539 | 0.948334926744129 | 0.702-1.282 | 12.2771464087321 | 13 | 0.505059362283095 | 0.0106046878200455 | 0.553170739830937 | 95.832949010559 | 22.2985218943405 | 19.855936 | 0.811351418389572 |
| HFpEF_BBJ | GCST90274838 | TGFA | Weighted_median | 14 | -0.0291285467520683 | 0.0991068756364641 | 0.768826330072823 | 0.971291600060821 | 0.800-1.180 | 12.2771464087321 | 13 | 0.505059362283095 | 0.0106046878200455 | 0.553170739830937 | 95.832949010559 | 22.2985218943405 | 19.855936 | 0.811351418389572 |
| HFpEF_BBJ | GCST90274838 | TGFA | Weighted_mode | 14 | -0.0026465727546261 | 0.136116886983779 | 0.984487402380012 | 0.997356926331504 | 0.764-1.302 | 12.2771464087321 | 13 | 0.505059362283095 | 0.0106046878200455 | 0.553170739830937 | 95.832949010559 | 22.2985218943405 | 19.855936 | 0.811351418389572 |
| HFpEF_BBJ | GCST90274818 | TGFB1 | Egger | 19 | 0.0154863619151641 | 0.16044262189064 | 0.923105412170508 | 1.01560689703084 | 0.742-1.391 | 12.0895896433304 | 18 | 0.842577723597729 | 0.0066875094967907 | 0.639141311687071 | 95.6536076829298 | 21.8306241445173 | 19.5703697206263 | 0.811351418389572 |
| HFpEF_BBJ | GCST90274818 | TGFB1 | IVW_FE | 19 | 0.0849508810966945 | 0.0616059453431245 | 0.167913359943389 | 1.08866359142341 | 0.965-1.228 | 12.0895896433304 | 18 | 0.842577723597729 | 0.0066875094967907 | 0.639141311687071 | 95.6536076829298 | 21.8306241445173 | 19.5703697206263 | 0.811351418389572 |
| HFpEF_BBJ | GCST90274818 | TGFB1 | IVW_RE | 19 | 0.0849508810966945 | 0.0616059453431245 | 0.167913359943389 | 1.08866359142341 | 0.965-1.228 | 12.0895896433304 | 18 | 0.842577723597729 | 0.0066875094967907 | 0.639141311687071 | 95.6536076829298 | 21.8306241445173 | 19.5703697206263 | 0.811351418389572 |
| HFpEF_BBJ | GCST90274818 | TGFB1 | Simple_mode | 19 | 0.0227693557465344 | 0.125432816092541 | 0.855954486994751 | 1.02303055621525 | 0.800-1.308 | 12.0895896433304 | 18 | 0.842577723597729 | 0.0066875094967907 | 0.639141311687071 | 95.6536076829298 | 21.8306241445173 | 19.5703697206263 | 0.811351418389572 |
| HFpEF_BBJ | GCST90274818 | TGFB1 | Weighted_median | 19 | 0.0166631451636731 | 0.085708536929621 | 0.845849849891646 | 1.01680274970603 | 0.860-1.203 | 12.0895896433304 | 18 | 0.842577723597729 | 0.0066875094967907 | 0.639141311687071 | 95.6536076829298 | 21.8306241445173 | 19.5703697206263 | 0.811351418389572 |
| HFpEF_BBJ | GCST90274818 | TGFB1 | Weighted_mode | 19 | 0.0076161317098014 | 0.098905156048931 | 0.938620048600037 | 1.00764520821086 | 0.830-1.223 | 12.0895896433304 | 18 | 0.842577723597729 | 0.0066875094967907 | 0.639141311687071 | 95.6536076829298 | 21.8306241445173 | 19.5703697206263 | 0.811351418389572 |
| HFpEF_BBJ | GCST90274839 | TNF | Egger | 14 | -0.1092435226515 | 0.108471448229143 | 0.313878184471619 | 0.896512069916656 | 0.725-1.109 | 10.532749656921 | 13 | 0.649896477565349 | 0.0117247747716868 | 0.342156061813981 | 95.6491350695942 | 21.9838136041068 | 19.7894139273356 | 0.970178245717634 |
| HFpEF_BBJ | GCST90274839 | TNF | IVW_FE | 14 | -0.0231890837549545 | 0.0596588079307812 | 0.697501739275216 | 0.977077716782038 | 0.869-1.098 | 10.532749656921 | 13 | 0.649896477565349 | 0.0117247747716868 | 0.342156061813981 | 95.6491350695942 | 21.9838136041068 | 19.7894139273356 | 0.970178245717634 |
| HFpEF_BBJ | GCST90274839 | TNF | IVW_RE | 14 | -0.0231890837549545 | 0.0596588079307812 | 0.697501739275216 | 0.977077716782038 | 0.869-1.098 | 10.532749656921 | 13 | 0.649896477565349 | 0.0117247747716868 | 0.342156061813981 | 95.6491350695942 | 21.9838136041068 | 19.7894139273356 | 0.970178245717634 |
| HFpEF_BBJ | GCST90274839 | TNF | Simple_mode | 14 | -0.0098026183713405 | 0.116592301575673 | 0.932995978853383 | 0.990245270685003 | 0.788-1.244 | 10.532749656921 | 13 | 0.649896477565349 | 0.0117247747716868 | 0.342156061813981 | 95.6491350695942 | 21.9838136041068 | 19.7894139273356 | 0.970178245717634 |
| HFpEF_BBJ | GCST90274839 | TNF | Weighted_median | 14 | -0.0464790940778089 | 0.0827371655833783 | 0.574274080387047 | 0.954584516831001 | 0.812-1.123 | 10.532749656921 | 13 | 0.649896477565349 | 0.0117247747716868 | 0.342156061813981 | 95.6491350695942 | 21.9838136041068 | 19.7894139273356 | 0.970178245717634 |
| HFpEF_BBJ | GCST90274839 | TNF | Weighted_mode | 14 | -0.0552573202313391 | 0.073656869066481 | 0.453134773402953 | 0.946241629508708 | 0.819-1.093 | 10.532749656921 | 13 | 0.649896477565349 | 0.0117247747716868 | 0.342156061813981 | 95.6491350695942 | 21.9838136041068 | 19.7894139273356 | 0.970178245717634 |
| HFpEF_BBJ | GCST90274830 | TNFRSF11B | Egger | 11 | -0.285739195118992 | 0.131622739676442 | 0.0299390830037389 | 0.751458574456401 | 0.581-0.973 | 6.12864404785434 | 10 | 0.804341757932046 | 0.013808948739599 | 0.320144548463101 | 98.0263432906328 | 54.2770018234406 | 19.8767361111111 | 0.323792831926838 |
| HFpEF_BBJ | GCST90274830 | TNFRSF11B | IVW_FE | 11 | -0.170290652310811 | 0.0619609054105146 | 0.0059894860666629 | 0.843419639100319 | 0.747-0.952 | 6.12864404785434 | 10 | 0.804341757932046 | 0.013808948739599 | 0.320144548463101 | 98.0263432906328 | 54.2770018234406 | 19.8767361111111 | 0.323792831926838 |
| HFpEF_BBJ | GCST90274830 | TNFRSF11B | IVW_RE | 11 | -0.170290652310811 | 0.0619609054105146 | 0.0059894860666629 | 0.843419639100319 | 0.747-0.952 | 6.12864404785434 | 10 | 0.804341757932046 | 0.013808948739599 | 0.320144548463101 | 98.0263432906328 | 54.2770018234406 | 19.8767361111111 | 0.323792831926838 |
| HFpEF_BBJ | GCST90274830 | TNFRSF11B | Simple_mode | 11 | -0.153436699159919 | 0.0992642489377591 | 0.122167423827713 | 0.857755059096178 | 0.706-1.042 | 6.12864404785434 | 10 | 0.804341757932046 | 0.013808948739599 | 0.320144548463101 | 98.0263432906328 | 54.2770018234406 | 19.8767361111111 | 0.323792831926838 |
| HFpEF_BBJ | GCST90274830 | TNFRSF11B | Weighted_median | 11 | -0.1953409493773 | 0.0783693706630083 | 0.0126823208198456 | 0.822554160912114 | 0.705-0.959 | 6.12864404785434 | 10 | 0.804341757932046 | 0.013808948739599 | 0.320144548463101 | 98.0263432906328 | 54.2770018234406 | 19.8767361111111 | 0.323792831926838 |
| HFpEF_BBJ | GCST90274830 | TNFRSF11B | Weighted_mode | 11 | -0.20468160093028 | 0.0750064575849874 | 0.0063555017228136 | 0.814906740657138 | 0.703-0.944 | 6.12864404785434 | 10 | 0.804341757932046 | 0.013808948739599 | 0.320144548463101 | 98.0263432906328 | 54.2770018234406 | 19.8767361111111 | 0.323792831926838 |
| HFpEF_BBJ | GCST90274841 | TNFRSF9 | Egger | 19 | 0.285881231180637 | 0.169788793726989 | 0.0922307343450921 | 1.33093437236076 | 0.954-1.856 | 12.6903455190002 | 18 | 0.809630411726044 | -0.0269416874564173 | 0.113722074400504 | 96.581381790537 | 27.8282161416693 | 19.9100594530321 | 0.924850401657192 |
| HFpEF_BBJ | GCST90274841 | TNFRSF9 | IVW_FE | 19 | 0.029671246379829 | 0.0508808316764851 | 0.559791144415727 | 1.03011582397417 | 0.932-1.138 | 12.6903455190002 | 18 | 0.809630411726044 | -0.0269416874564173 | 0.113722074400504 | 96.581381790537 | 27.8282161416693 | 19.9100594530321 | 0.924850401657192 |
| HFpEF_BBJ | GCST90274841 | TNFRSF9 | IVW_RE | 19 | 0.029671246379829 | 0.0508808316764851 | 0.559791144415727 | 1.03011582397417 | 0.932-1.138 | 12.6903455190002 | 18 | 0.809630411726044 | -0.0269416874564173 | 0.113722074400504 | 96.581381790537 | 27.8282161416693 | 19.9100594530321 | 0.924850401657192 |
| HFpEF_BBJ | GCST90274841 | TNFRSF9 | Simple_mode | 19 | -0.0097448434654368 | 0.115795886825033 | 0.932932917182678 | 0.99030248366506 | 0.789-1.243 | 12.6903455190002 | 18 | 0.809630411726044 | -0.0269416874564173 | 0.113722074400504 | 96.581381790537 | 27.8282161416693 | 19.9100594530321 | 0.924850401657192 |
| HFpEF_BBJ | GCST90274841 | TNFRSF9 | Weighted_median | 19 | 0.0293571098378444 | 0.0730626541607122 | 0.687825828758687 | 1.02979227777289 | 0.892-1.188 | 12.6903455190002 | 18 | 0.809630411726044 | -0.0269416874564173 | 0.113722074400504 | 96.581381790537 | 27.8282161416693 | 19.9100594530321 | 0.924850401657192 |
| HFpEF_BBJ | GCST90274841 | TNFRSF9 | Weighted_mode | 19 | 0.0038491441896327 | 0.0960363505386128 | 0.968029286406653 | 1.00385656165905 | 0.832-1.212 | 12.6903455190002 | 18 | 0.809630411726044 | -0.0269416874564173 | 0.113722074400504 | 96.581381790537 | 27.8282161416693 | 19.9100594530321 | 0.924850401657192 |
| HFpEF_BBJ | GCST90274843 | TNFSF10 | Egger | 15 | -0.067092626283975 | 0.102200001950918 | 0.51151300940472 | 0.935108581692175 | 0.765-1.143 | 12.8248131409721 | 14 | 0.540362136592372 | 0.0134544103938053 | 0.275089989304659 | 97.1387095281827 | 40.4358406282309 | 19.6059503477637 | 0.924850401657192 |
| HFpEF_BBJ | GCST90274843 | TNFSF10 | IVW_FE | 15 | 0.0295710827281875 | 0.0509968593398852 | 0.562008451831837 | 1.03001264897891 | 0.932-1.138 | 12.8248131409721 | 14 | 0.540362136592372 | 0.0134544103938053 | 0.275089989304659 | 97.1387095281827 | 40.4358406282309 | 19.6059503477637 | 0.924850401657192 |
| HFpEF_BBJ | GCST90274843 | TNFSF10 | IVW_RE | 15 | 0.0295710827281875 | 0.0509968593398852 | 0.562008451831837 | 1.03001264897891 | 0.932-1.138 | 12.8248131409721 | 14 | 0.540362136592372 | 0.0134544103938053 | 0.275089989304659 | 97.1387095281827 | 40.4358406282309 | 19.6059503477637 | 0.924850401657192 |
| HFpEF_BBJ | GCST90274843 | TNFSF10 | Simple_mode | 15 | 0.0935582763224348 | 0.123588851499211 | 0.449042514836242 | 1.09807459322579 | 0.862-1.399 | 12.8248131409721 | 14 | 0.540362136592372 | 0.0134544103938053 | 0.275089989304659 | 97.1387095281827 | 40.4358406282309 | 19.6059503477637 | 0.924850401657192 |
| HFpEF_BBJ | GCST90274843 | TNFSF10 | Weighted_median | 15 | 0.108047100901339 | 0.073998771414075 | 0.144257041952023 | 1.11410021927518 | 0.964-1.288 | 12.8248131409721 | 14 | 0.540362136592372 | 0.0134544103938053 | 0.275089989304659 | 97.1387095281827 | 40.4358406282309 | 19.6059503477637 | 0.924850401657192 |
| HFpEF_BBJ | GCST90274843 | TNFSF10 | Weighted_mode | 15 | 0.101262296028419 | 0.0846778433514612 | 0.23175373074228 | 1.1065668517917 | 0.937-1.306 | 12.8248131409721 | 14 | 0.540362136592372 | 0.0134544103938053 | 0.275089989304659 | 97.1387095281827 | 40.4358406282309 | 19.6059503477637 | 0.924850401657192 |
| HFpEF_BBJ | GCST90274844 | TNFSF11 | Egger | 22 | 0.299030646167467 | 0.123232782828189 | 0.0152431030291087 | 1.34855095075792 | 1.059-1.717 | 25.8841761813564 | 21 | 0.21089987767489 | -0.0308795355033702 | 0.0103770281360871 | 97.2373653375678 | 36.7477798730277 | 19.6500334150145 | 0.98569947061312 |
| HFpEF_BBJ | GCST90274844 | TNFSF11 | IVW_FE | 22 | 0.0075137962453483 | 0.0474287011013192 | 0.874123505691806 | 1.0075420956466 | 0.918-1.106 | 25.8841761813564 | 21 | 0.21089987767489 | -0.0308795355033702 | 0.0103770281360871 | 97.2373653375678 | 36.7477798730277 | 19.6500334150145 | 0.98569947061312 |
| HFpEF_BBJ | GCST90274844 | TNFSF11 | IVW_RE | 22 | 0.0075137962453483 | 0.0526561081940547 | 0.886530572454747 | 1.0075420956466 | 0.909-1.117 | 25.8841761813564 | 21 | 0.21089987767489 | -0.0308795355033702 | 0.0103770281360871 | 97.2373653375678 | 36.7477798730277 | 19.6500334150145 | 0.98569947061312 |
| HFpEF_BBJ | GCST90274844 | TNFSF11 | Simple_mode | 22 | 0.0568605660707872 | 0.0956369528108926 | 0.552146996890442 | 1.05850820814679 | 0.878-1.277 | 25.8841761813564 | 21 | 0.21089987767489 | -0.0308795355033702 | 0.0103770281360871 | 97.2373653375678 | 36.7477798730277 | 19.6500334150145 | 0.98569947061312 |
| HFpEF_BBJ | GCST90274844 | TNFSF11 | Weighted_median | 22 | 0.123735847813837 | 0.0663663694261539 | 0.0622605024455571 | 1.13171688602259 | 0.994-1.289 | 25.8841761813564 | 21 | 0.21089987767489 | -0.0308795355033702 | 0.0103770281360871 | 97.2373653375678 | 36.7477798730277 | 19.6500334150145 | 0.98569947061312 |
| HFpEF_BBJ | GCST90274844 | TNFSF11 | Weighted_mode | 22 | 0.104592385709955 | 0.0723630912092359 | 0.148350320862291 | 1.11025796109824 | 0.963-1.279 | 25.8841761813564 | 21 | 0.21089987767489 | -0.0308795355033702 | 0.0103770281360871 | 97.2373653375678 | 36.7477798730277 | 19.6500334150145 | 0.98569947061312 |
| HFpEF_BBJ | GCST90274846 | TNFSF12 | Egger | 23 | -0.140833888780308 | 0.188848235658337 | 0.455817434695747 | 0.868633589499273 | 0.600-1.258 | 41.3530219618092 | 22 | 0.0074790416990005 | 0.0074660092944439 | 0.634713748805949 | 96.1934073898889 | 25.4004315012173 | 19.569376615915 | 0.924850401657192 |
| HFpEF_BBJ | GCST90274846 | TNFSF12 | IVW_FE | 23 | -0.0591171034622226 | 0.0558650271428122 | 0.289958300997255 | 0.942596381394092 | 0.845-1.052 | 41.3530219618092 | 22 | 0.0074790416990005 | 0.0074660092944439 | 0.634713748805949 | 96.1934073898889 | 25.4004315012173 | 19.569376615915 | 0.924850401657192 |
| HFpEF_BBJ | GCST90274846 | TNFSF12 | IVW_RE | 23 | -0.0591171034622226 | 0.0765918041689922 | 0.440205443959937 | 0.942596381394092 | 0.811-1.095 | 41.3530219618092 | 22 | 0.0074790416990005 | 0.0074660092944439 | 0.634713748805949 | 96.1934073898889 | 25.4004315012173 | 19.569376615915 | 0.924850401657192 |
| HFpEF_BBJ | GCST90274846 | TNFSF12 | Simple_mode | 23 | 0.0887030553493082 | 0.248314258546696 | 0.720926403323302 | 1.0927561200597 | 0.672-1.778 | 41.3530219618092 | 22 | 0.0074790416990005 | 0.0074660092944439 | 0.634713748805949 | 96.1934073898889 | 25.4004315012173 | 19.569376615915 | 0.924850401657192 |
| HFpEF_BBJ | GCST90274846 | TNFSF12 | Weighted_median | 23 | 0.0095233036064585 | 0.0965214652843178 | 0.921404150314103 | 1.00956879455561 | 0.836-1.220 | 41.3530219618092 | 22 | 0.0074790416990005 | 0.0074660092944439 | 0.634713748805949 | 96.1934073898889 | 25.4004315012173 | 19.569376615915 | 0.924850401657192 |
| HFpEF_BBJ | GCST90274846 | TNFSF12 | Weighted_mode | 23 | 0.0507405766443835 | 0.11506603129055 | 0.659235289298414 | 1.05204993155489 | 0.840-1.318 | 41.3530219618092 | 22 | 0.0074790416990005 | 0.0074660092944439 | 0.634713748805949 | 96.1934073898889 | 25.4004315012173 | 19.569376615915 | 0.924850401657192 |
| HFpEF_BBJ | GCST90274842 | TNFSF14 | Egger | 18 | 0.0357412769844937 | 0.0657435141638074 | 0.586684277092418 | 1.03638767445691 | 0.911-1.179 | 14.5493987827002 | 17 | 0.627902318762298 | -0.0067339770459486 | 0.45325070210114 | 97.3867252698562 | 38.2135874691105 | 20.0490086879038 | 0.988573538303378 |
| HFpEF_BBJ | GCST90274842 | TNFSF14 | IVW_FE | 18 | -0.0030356745273003 | 0.040609087328116 | 0.940410778782364 | 0.996968928473702 | 0.921-1.080 | 14.5493987827002 | 17 | 0.627902318762298 | -0.0067339770459486 | 0.45325070210114 | 97.3867252698562 | 38.2135874691105 | 20.0490086879038 | 0.988573538303378 |
| HFpEF_BBJ | GCST90274842 | TNFSF14 | IVW_RE | 18 | -0.0030356745273003 | 0.040609087328116 | 0.940410778782364 | 0.996968928473702 | 0.921-1.080 | 14.5493987827002 | 17 | 0.627902318762298 | -0.0067339770459486 | 0.45325070210114 | 97.3867252698562 | 38.2135874691105 | 20.0490086879038 | 0.988573538303378 |
| HFpEF_BBJ | GCST90274842 | TNFSF14 | Simple_mode | 18 | -0.0868066307398328 | 0.0983626433230841 | 0.377497698239407 | 0.916854369944096 | 0.756-1.112 | 14.5493987827002 | 17 | 0.627902318762298 | -0.0067339770459486 | 0.45325070210114 | 97.3867252698562 | 38.2135874691105 | 20.0490086879038 | 0.988573538303378 |
| HFpEF_BBJ | GCST90274842 | TNFSF14 | Weighted_median | 18 | -0.0278847124959996 | 0.0578967778710243 | 0.630070192992942 | 0.972500477491331 | 0.868-1.089 | 14.5493987827002 | 17 | 0.627902318762298 | -0.0067339770459486 | 0.45325070210114 | 97.3867252698562 | 38.2135874691105 | 20.0490086879038 | 0.988573538303378 |
| HFpEF_BBJ | GCST90274842 | TNFSF14 | Weighted_mode | 18 | -0.0391105717249523 | 0.0601419863146372 | 0.515495901131448 | 0.961644372590499 | 0.855-1.082 | 14.5493987827002 | 17 | 0.627902318762298 | -0.0067339770459486 | 0.45325070210114 | 97.3867252698562 | 38.2135874691105 | 20.0490086879038 | 0.988573538303378 |
| HFpEF_BBJ | GCST90274845 | TSLP | Egger | 12 | -0.0599503758480322 | 0.246969681739703 | 0.808203821780997 | 0.941811269010175 | 0.580-1.528 | 3.31670781437791 | 11 | 0.985843690146649 | 0.0117466793332388 | 0.620363151982716 | 95.8894344548072 | 22.3652931703222 | 19.6714585166399 | 0.924850401657192 |
| HFpEF_BBJ | GCST90274845 | TSLP | IVW_FE | 12 | 0.0567304668829658 | 0.0742019599104909 | 0.444544702712446 | 1.05837050604627 | 0.915-1.224 | 3.31670781437791 | 11 | 0.985843690146649 | 0.0117466793332388 | 0.620363151982716 | 95.8894344548072 | 22.3652931703222 | 19.6714585166399 | 0.924850401657192 |
| HFpEF_BBJ | GCST90274845 | TSLP | IVW_RE | 12 | 0.0567304668829658 | 0.0742019599104909 | 0.444544702712446 | 1.05837050604627 | 0.915-1.224 | 3.31670781437791 | 11 | 0.985843690146649 | 0.0117466793332388 | 0.620363151982716 | 95.8894344548072 | 22.3652931703222 | 19.6714585166399 | 0.924850401657192 |
| HFpEF_BBJ | GCST90274845 | TSLP | Simple_mode | 12 | 0.128090428849176 | 0.137470649296644 | 0.351457650433164 | 1.13665578452427 | 0.868-1.488 | 3.31670781437791 | 11 | 0.985843690146649 | 0.0117466793332388 | 0.620363151982716 | 95.8894344548072 | 22.3652931703222 | 19.6714585166399 | 0.924850401657192 |
| HFpEF_BBJ | GCST90274845 | TSLP | Weighted_median | 12 | 0.0292020248940391 | 0.0968934489905542 | 0.76312256185749 | 1.02963258487866 | 0.852-1.245 | 3.31670781437791 | 11 | 0.985843690146649 | 0.0117466793332388 | 0.620363151982716 | 95.8894344548072 | 22.3652931703222 | 19.6714585166399 | 0.924850401657192 |
| HFpEF_BBJ | GCST90274845 | TSLP | Weighted_mode | 12 | -0.000558260852739 | 0.122358199974063 | 0.996359654113706 | 0.999441894945857 | 0.786-1.270 | 3.31670781437791 | 11 | 0.985843690146649 | 0.0117466793332388 | 0.620363151982716 | 95.8894344548072 | 22.3652931703222 | 19.6714585166399 | 0.924850401657192 |
| HFpEF_BBJ | GCST90274848 | VEGFA | Egger | 20 | 0.0058108478418438 | 0.0514968472479357 | 0.910158273764179 | 1.00582776356719 | 0.909-1.113 | 12.0019929894545 | 19 | 0.885540126014982 | 0.0038195670428823 | 0.63282334618792 | 98.9804102144748 | 99.1542956904783 | 19.634066587396 | 0.924850401657192 |
| HFpEF_BBJ | GCST90274848 | VEGFA | IVW_FE | 20 | 0.0246981688578008 | 0.0330006083924122 | 0.454209539090583 | 1.02500569518994 | 0.961-1.093 | 12.0019929894545 | 19 | 0.885540126014982 | 0.0038195670428823 | 0.63282334618792 | 98.9804102144748 | 99.1542956904783 | 19.634066587396 | 0.924850401657192 |
| HFpEF_BBJ | GCST90274848 | VEGFA | IVW_RE | 20 | 0.0246981688578008 | 0.0330006083924122 | 0.454209539090583 | 1.02500569518994 | 0.961-1.093 | 12.0019929894545 | 19 | 0.885540126014982 | 0.0038195670428823 | 0.63282334618792 | 98.9804102144748 | 99.1542956904783 | 19.634066587396 | 0.924850401657192 |
| HFpEF_BBJ | GCST90274848 | VEGFA | Simple_mode | 20 | 0.0009808108927127 | 0.085888640479236 | 0.990888703610305 | 1.00098129204501 | 0.846-1.185 | 12.0019929894545 | 19 | 0.885540126014982 | 0.0038195670428823 | 0.63282334618792 | 98.9804102144748 | 99.1542956904783 | 19.634066587396 | 0.924850401657192 |
| HFpEF_BBJ | GCST90274848 | VEGFA | Weighted_median | 20 | 0.0201223982707817 | 0.039604073276693 | 0.611390853311984 | 1.02032621854893 | 0.944-1.103 | 12.0019929894545 | 19 | 0.885540126014982 | 0.0038195670428823 | 0.63282334618792 | 98.9804102144748 | 99.1542956904783 | 19.634066587396 | 0.924850401657192 |
| HFpEF_BBJ | GCST90274848 | VEGFA | Weighted_mode | 20 | 0.0188918489866437 | 0.0377042814341489 | 0.616333717495091 | 1.0190714290496 | 0.946-1.097 | 12.0019929894545 | 19 | 0.885540126014982 | 0.0038195670428823 | 0.63282334618792 | 98.9804102144748 | 99.1542956904783 | 19.634066587396 | 0.924850401657192 |

| outcome | gcst | gene | method | n_iv | beta | se | p | OR | OR_95CI | Q | Q_df | Q_p | egger_intercept | egger_intercept_p | I2_GX | mean_F | min_F | FDR |
|---|---|---|---|---|---|---|---|---|---|---|---|---|---|---|---|---|---|---|
| HFrEFmeta | GCST90274759 | ADA | Egger | 5 | 0.152913349109902 | 0.192627073134952 | 0.42729380184176 | 1.16522400687078 | 0.799-1.700 | 7.69568943917649 | 4 | 0.103383438278741 | -0.0090819974019701 | 0.647310183381091 | 96.9712819413922 | 47.5149072720538 | 19.8512971476825 | 0.809480219636278 |
| HFrEFmeta | GCST90274759 | ADA | IVW_FE | 5 | 0.0738297973644376 | 0.0548902397677934 | 0.178610968742957 | 1.07662354573602 | 0.967-1.199 | 7.69568943917649 | 4 | 0.103383438278741 | -0.0090819974019701 | 0.647310183381091 | 96.9712819413922 | 47.5149072720538 | 19.8512971476825 | 0.809480219636278 |
| HFrEFmeta | GCST90274759 | ADA | IVW_RE | 5 | 0.0738297973644376 | 0.0761357970886109 | 0.332190058805966 | 1.07662354573602 | 0.927-1.250 | 7.69568943917649 | 4 | 0.103383438278741 | -0.0090819974019701 | 0.647310183381091 | 96.9712819413922 | 47.5149072720538 | 19.8512971476825 | 0.809480219636278 |
| HFrEFmeta | GCST90274759 | ADA | Simple_mode | 5 | 0.147838422898609 | 0.117623160900891 | 0.20879640068106 | 1.15932556076513 | 0.921-1.460 | 7.69568943917649 | 4 | 0.103383438278741 | -0.0090819974019701 | 0.647310183381091 | 96.9712819413922 | 47.5149072720538 | 19.8512971476825 | 0.809480219636278 |
| HFrEFmeta | GCST90274759 | ADA | Weighted_median | 5 | 0.106031323172357 | 0.0645898636422599 | 0.100670991596152 | 1.11185670284023 | 0.980-1.262 | 7.69568943917649 | 4 | 0.103383438278741 | -0.0090819974019701 | 0.647310183381091 | 96.9712819413922 | 47.5149072720538 | 19.8512971476825 | 0.809480219636278 |
| HFrEFmeta | GCST90274759 | ADA | Weighted_mode | 5 | 0.114819454122288 | 0.0657613337460592 | 0.0808105147891456 | 1.12167090623112 | 0.986-1.276 | 7.69568943917649 | 4 | 0.103383438278741 | -0.0090819974019701 | 0.647310183381091 | 96.9712819413922 | 47.5149072720538 | 19.8512971476825 | 0.809480219636278 |
| HFrEFmeta | GCST90274760 | ARTN | Egger | 14 | 0.0592793352645838 | 0.172927693673083 | 0.731750135996715 | 1.06107159406173 | 0.756-1.489 | 25.3549579400173 | 13 | 0.0207244961246721 | -0.005018316804934 | 0.749443675783864 | 95.6775184485283 | 21.6411293552155 | 19.6304113916806 | 0.98128991689426 |
| HFrEFmeta | GCST90274760 | ARTN | IVW_FE | 14 | 0.0075400140066085 | 0.0417910315026601 | 0.856821424707324 | 1.007568511491 | 0.928-1.094 | 25.3549579400173 | 13 | 0.0207244961246721 | -0.005018316804934 | 0.749443675783864 | 95.6775184485283 | 21.6411293552155 | 19.6304113916806 | 0.98128991689426 |
| HFrEFmeta | GCST90274760 | ARTN | IVW_RE | 14 | 0.0075400140066085 | 0.0583637060928119 | 0.89720721633141 | 1.007568511491 | 0.899-1.130 | 25.3549579400173 | 13 | 0.0207244961246721 | -0.005018316804934 | 0.749443675783864 | 95.6775184485283 | 21.6411293552155 | 19.6304113916806 | 0.98128991689426 |
| HFrEFmeta | GCST90274760 | ARTN | Simple_mode | 14 | -0.0826070052820991 | 0.108664447209591 | 0.447133436178441 | 0.920712911440654 | 0.744-1.139 | 25.3549579400173 | 13 | 0.0207244961246721 | -0.005018316804934 | 0.749443675783864 | 95.6775184485283 | 21.6411293552155 | 19.6304113916806 | 0.98128991689426 |
| HFrEFmeta | GCST90274760 | ARTN | Weighted_median | 14 | -0.047254076715483 | 0.060705131586583 | 0.436321566675811 | 0.953845016991045 | 0.847-1.074 | 25.3549579400173 | 13 | 0.0207244961246721 | -0.005018316804934 | 0.749443675783864 | 95.6775184485283 | 21.6411293552155 | 19.6304113916806 | 0.98128991689426 |
| HFrEFmeta | GCST90274760 | ARTN | Weighted_mode | 14 | -0.0950842869417615 | 0.112164697970843 | 0.396593780428161 | 0.909296289434798 | 0.730-1.133 | 25.3549579400173 | 13 | 0.0207244961246721 | -0.005018316804934 | 0.749443675783864 | 95.6775184485283 | 21.6411293552155 | 19.6304113916806 | 0.98128991689426 |
| HFrEFmeta | GCST90274761 | AXIN1 | Egger | 4 | 0.418110977009781 | 0.563414012877976 | 0.458025203514595 | 1.51908924903056 | 0.503-4.583 | 7.30858379929505 | 3 | 0.0626862028344203 | -0.0312981280499513 | 0.515184835264368 | 95.8286166238127 | 21.4448386560193 | 19.5613260663934 | 0.909847050368547 |
| HFrEFmeta | GCST90274761 | AXIN1 | IVW_FE | 4 | 0.0617588690938735 | 0.0763949452299412 | 0.418851347312621 | 1.06370582145285 | 0.916-1.236 | 7.30858379929505 | 3 | 0.0626862028344203 | -0.0312981280499513 | 0.515184835264368 | 95.8286166238127 | 21.4448386560193 | 19.5613260663934 | 0.909847050368547 |
| HFrEFmeta | GCST90274761 | AXIN1 | IVW_RE | 4 | 0.0617588690938735 | 0.119239627861014 | 0.604500739667886 | 1.06370582145285 | 0.842-1.344 | 7.30858379929505 | 3 | 0.0626862028344203 | -0.0312981280499513 | 0.515184835264368 | 95.8286166238127 | 21.4448386560193 | 19.5613260663934 | 0.909847050368547 |
| HFrEFmeta | GCST90274761 | AXIN1 | Simple_mode | 4 | 0.188668381858563 | 0.183006336478678 | 0.302569394673496 | 1.20764041060461 | 0.844-1.729 | 7.30858379929505 | 3 | 0.0626862028344203 | -0.0312981280499513 | 0.515184835264368 | 95.8286166238127 | 21.4448386560193 | 19.5613260663934 | 0.909847050368547 |
| HFrEFmeta | GCST90274761 | AXIN1 | Weighted_median | 4 | 0.185227519680287 | 0.106703564432256 | 0.0825801883005847 | 1.2034922271473 | 0.976-1.483 | 7.30858379929505 | 3 | 0.0626862028344203 | -0.0312981280499513 | 0.515184835264368 | 95.8286166238127 | 21.4448386560193 | 19.5613260663934 | 0.909847050368547 |
| HFrEFmeta | GCST90274761 | AXIN1 | Weighted_mode | 4 | 0.207654454551972 | 0.115703489147176 | 0.0726995781630199 | 1.23078780293856 | 0.981-1.544 | 7.30858379929505 | 3 | 0.0626862028344203 | -0.0312981280499513 | 0.515184835264368 | 95.8286166238127 | 21.4448386560193 | 19.5613260663934 | 0.909847050368547 |
| HFrEFmeta | GCST90274763 | CASP8 | Egger | 9 | 0.333114501442368 | 0.308341613517386 | 0.279989760264105 | 1.39530705399374 | 0.762-2.553 | 4.42841020735506 | 8 | 0.816551980496801 | -0.0187726342618701 | 0.393377644509366 | 95.0140524848726 | 21.2538369968349 | 19.7960512497375 | 0.809480219636278 |
| HFrEFmeta | GCST90274763 | CASP8 | IVW_FE | 9 | 0.0753420861554692 | 0.0621397984580139 | 0.225335938302113 | 1.07825294320563 | 0.955-1.218 | 4.42841020735506 | 8 | 0.816551980496801 | -0.0187726342618701 | 0.393377644509366 | 95.0140524848726 | 21.2538369968349 | 19.7960512497375 | 0.809480219636278 |
| HFrEFmeta | GCST90274763 | CASP8 | IVW_RE | 9 | 0.0753420861554692 | 0.0621397984580139 | 0.225335938302113 | 1.07825294320563 | 0.955-1.218 | 4.42841020735506 | 8 | 0.816551980496801 | -0.0187726342618701 | 0.393377644509366 | 95.0140524848726 | 21.2538369968349 | 19.7960512497375 | 0.809480219636278 |
| HFrEFmeta | GCST90274763 | CASP8 | Simple_mode | 9 | 0.105313698440044 | 0.118918651984086 | 0.375836102257783 | 1.11105909319792 | 0.880-1.403 | 4.42841020735506 | 8 | 0.816551980496801 | -0.0187726342618701 | 0.393377644509366 | 95.0140524848726 | 21.2538369968349 | 19.7960512497375 | 0.809480219636278 |
| HFrEFmeta | GCST90274763 | CASP8 | Weighted_median | 9 | 0.101448876624573 | 0.081286003656991 | 0.212013288847191 | 1.10677333495686 | 0.944-1.298 | 4.42841020735506 | 8 | 0.816551980496801 | -0.0187726342618701 | 0.393377644509366 | 95.0140524848726 | 21.2538369968349 | 19.7960512497375 | 0.809480219636278 |
| HFrEFmeta | GCST90274763 | CASP8 | Weighted_mode | 9 | 0.115594627358242 | 0.116678783326945 | 0.321828086085187 | 1.12254073258668 | 0.893-1.411 | 4.42841020735506 | 8 | 0.816551980496801 | -0.0187726342618701 | 0.393377644509366 | 95.0140524848726 | 21.2538369968349 | 19.7960512497375 | 0.809480219636278 |
| HFrEFmeta | GCST90274764 | CCL11 | Egger | 11 | -0.367685302279348 | 0.209023367877668 | 0.0785667843836091 | 0.692335023663621 | 0.460-1.043 | 14.7880577722846 | 10 | 0.139982065266951 | 0.0279333972679391 | 0.121323372695345 | 96.4217615359632 | 26.4288822621784 | 19.642624 | 0.809480219636278 |
| HFrEFmeta | GCST90274764 | CCL11 | IVW_FE | 11 | -0.0558331035970272 | 0.0494482389286293 | 0.258846293703567 | 0.945696956140496 | 0.858-1.042 | 14.7880577722846 | 10 | 0.139982065266951 | 0.0279333972679391 | 0.121323372695345 | 96.4217615359632 | 26.4288822621784 | 19.642624 | 0.809480219636278 |
| HFrEFmeta | GCST90274764 | CCL11 | IVW_RE | 11 | -0.0558331035970272 | 0.0601321037808971 | 0.353144428803226 | 0.945696956140496 | 0.841-1.064 | 14.7880577722846 | 10 | 0.139982065266951 | 0.0279333972679391 | 0.121323372695345 | 96.4217615359632 | 26.4288822621784 | 19.642624 | 0.809480219636278 |
| HFrEFmeta | GCST90274764 | CCL11 | Simple_mode | 11 | -0.0894607983990652 | 0.132931387666487 | 0.500956984738959 | 0.914424111310783 | 0.705-1.187 | 14.7880577722846 | 10 | 0.139982065266951 | 0.0279333972679391 | 0.121323372695345 | 96.4217615359632 | 26.4288822621784 | 19.642624 | 0.809480219636278 |
| HFrEFmeta | GCST90274764 | CCL11 | Weighted_median | 11 | -0.0490032677860255 | 0.0713452075891431 | 0.492178918943905 | 0.952178018179399 | 0.828-1.095 | 14.7880577722846 | 10 | 0.139982065266951 | 0.0279333972679391 | 0.121323372695345 | 96.4217615359632 | 26.4288822621784 | 19.642624 | 0.809480219636278 |
| HFrEFmeta | GCST90274764 | CCL11 | Weighted_mode | 11 | -0.0491461845096287 | 0.117820125770266 | 0.6765840958893 | 0.952041945740499 | 0.756-1.199 | 14.7880577722846 | 10 | 0.139982065266951 | 0.0279333972679391 | 0.121323372695345 | 96.4217615359632 | 26.4288822621784 | 19.642624 | 0.809480219636278 |
| HFrEFmeta | GCST90274824 | CCL13 | Egger | 14 | 0.0442539970336307 | 0.0524638701193831 | 0.398941166134783 | 1.04524781101789 | 0.943-1.158 | 10.7901516892663 | 13 | 0.628392198060703 | 0.0009861922897666 | 0.876424799239475 | 98.3392804436254 | 66.4025968374256 | 19.7185681451416 | 0.809480219636278 |
| HFrEFmeta | GCST90274824 | CCL13 | IVW_FE | 14 | 0.0511331520807433 | 0.0282037074256831 | 0.0698327481578296 | 1.05246302159504 | 0.996-1.112 | 10.7901516892663 | 13 | 0.628392198060703 | 0.0009861922897666 | 0.876424799239475 | 98.3392804436254 | 66.4025968374256 | 19.7185681451416 | 0.809480219636278 |
| HFrEFmeta | GCST90274824 | CCL13 | IVW_RE | 14 | 0.0511331520807433 | 0.0282037074256831 | 0.0698327481578296 | 1.05246302159504 | 0.996-1.112 | 10.7901516892663 | 13 | 0.628392198060703 | 0.0009861922897666 | 0.876424799239475 | 98.3392804436254 | 66.4025968374256 | 19.7185681451416 | 0.809480219636278 |
| HFrEFmeta | GCST90274824 | CCL13 | Simple_mode | 14 | 0.0720122595138893 | 0.0539824695413665 | 0.18220601086755 | 1.07466851889669 | 0.967-1.195 | 10.7901516892663 | 13 | 0.628392198060703 | 0.0009861922897666 | 0.876424799239475 | 98.3392804436254 | 66.4025968374256 | 19.7185681451416 | 0.809480219636278 |
| HFrEFmeta | GCST90274824 | CCL13 | Weighted_median | 14 | 0.0675824733600847 | 0.0362003467465859 | 0.061915376321455 | 1.06991849573265 | 0.997-1.149 | 10.7901516892663 | 13 | 0.628392198060703 | 0.0009861922897666 | 0.876424799239475 | 98.3392804436254 | 66.4025968374256 | 19.7185681451416 | 0.809480219636278 |
| HFrEFmeta | GCST90274824 | CCL13 | Weighted_mode | 14 | 0.0649010257775575 | 0.0382851660132676 | 0.0900374257438128 | 1.06705340837625 | 0.990-1.150 | 10.7901516892663 | 13 | 0.628392198060703 | 0.0009861922897666 | 0.876424799239475 | 98.3392804436254 | 66.4025968374256 | 19.7185681451416 | 0.809480219636278 |
| HFrEFmeta | GCST90274765 | CCL19 | Egger | 17 | 0.024366787907516 | 0.0552371742248871 | 0.659118712549122 | 1.02466608410205 | 0.920-1.142 | 22.3765611741804 | 16 | 0.131443707807504 | -0.0044496026586128 | 0.461314942186252 | 98.1082587414829 | 49.8148378431819 | 19.7910913872452 | 0.968935548198075 |
| HFrEFmeta | GCST90274765 | CCL19 | IVW_FE | 17 | -0.0076511789094296 | 0.0284120014609292 | 0.787703519746423 | 0.992378016851806 | 0.939-1.049 | 22.3765611741804 | 16 | 0.131443707807504 | -0.0044496026586128 | 0.461314942186252 | 98.1082587414829 | 49.8148378431819 | 19.7910913872452 | 0.968935548198075 |
| HFrEFmeta | GCST90274765 | CCL19 | IVW_RE | 17 | -0.0076511789094296 | 0.0335999405920021 | 0.819868540782987 | 0.992378016851806 | 0.929-1.060 | 22.3765611741804 | 16 | 0.131443707807504 | -0.0044496026586128 | 0.461314942186252 | 98.1082587414829 | 49.8148378431819 | 19.7910913872452 | 0.968935548198075 |
| HFrEFmeta | GCST90274765 | CCL19 | Simple_mode | 17 | -0.103269572393869 | 0.0862062934185819 | 0.230942158878687 | 0.901883817729213 | 0.762-1.068 | 22.3765611741804 | 16 | 0.131443707807504 | -0.0044496026586128 | 0.461314942186252 | 98.1082587414829 | 49.8148378431819 | 19.7910913872452 | 0.968935548198075 |
| HFrEFmeta | GCST90274765 | CCL19 | Weighted_median | 17 | -0.0317469151832735 | 0.0419967344471992 | 0.449686544345798 | 0.968751727409994 | 0.892-1.052 | 22.3765611741804 | 16 | 0.131443707807504 | -0.0044496026586128 | 0.461314942186252 | 98.1082587414829 | 49.8148378431819 | 19.7910913872452 | 0.968935548198075 |
| HFrEFmeta | GCST90274765 | CCL19 | Weighted_mode | 17 | -0.0336872014993473 | 0.048861303534921 | 0.490543014723106 | 0.966873894045942 | 0.879-1.064 | 22.3765611741804 | 16 | 0.131443707807504 | -0.0044496026586128 | 0.461314942186252 | 98.1082587414829 | 49.8148378431819 | 19.7910913872452 | 0.968935548198075 |
| HFrEFmeta | GCST90274821 | CCL2 | Egger | 13 | -0.020042006489041 | 0.0678882633098553 | 0.767825448970271 | 0.980157499466717 | 0.858-1.120 | 15.5121421967006 | 12 | 0.214615885631408 | 0.003451578459392 | 0.6738011572005 | 97.6844566865447 | 55.7372073284797 | 19.598030551698 | 0.98128991689426 |
| HFrEFmeta | GCST90274821 | CCL2 | IVW_FE | 13 | 0.0041109411197013 | 0.0307988790903832 | 0.893816175040162 | 1.0041194026291 | 0.945-1.067 | 15.5121421967006 | 12 | 0.214615885631408 | 0.003451578459392 | 0.6738011572005 | 97.6844566865447 | 55.7372073284797 | 19.598030551698 | 0.98128991689426 |
| HFrEFmeta | GCST90274821 | CCL2 | IVW_RE | 13 | 0.0041109411197013 | 0.0350171000013698 | 0.906544587107204 | 1.0041194026291 | 0.938-1.075 | 15.5121421967006 | 12 | 0.214615885631408 | 0.003451578459392 | 0.6738011572005 | 97.6844566865447 | 55.7372073284797 | 19.598030551698 | 0.98128991689426 |
| HFrEFmeta | GCST90274821 | CCL2 | Simple_mode | 13 | 0.068294050965487 | 0.0827941911231837 | 0.409448098312578 | 1.07068009671078 | 0.910-1.259 | 15.5121421967006 | 12 | 0.214615885631408 | 0.003451578459392 | 0.6738011572005 | 97.6844566865447 | 55.7372073284797 | 19.598030551698 | 0.98128991689426 |
| HFrEFmeta | GCST90274821 | CCL2 | Weighted_median | 13 | 0.0085462738425776 | 0.0428850514314038 | 0.842041155112059 | 1.00858289749846 | 0.927-1.097 | 15.5121421967006 | 12 | 0.214615885631408 | 0.003451578459392 | 0.6738011572005 | 97.6844566865447 | 55.7372073284797 | 19.598030551698 | 0.98128991689426 |
| HFrEFmeta | GCST90274821 | CCL2 | Weighted_mode | 13 | -0.0175303190456898 | 0.0461852237636758 | 0.704267950455118 | 0.982622443038687 | 0.898-1.076 | 15.5121421967006 | 12 | 0.214615885631408 | 0.003451578459392 | 0.6738011572005 | 97.6844566865447 | 55.7372073284797 | 19.598030551698 | 0.98128991689426 |
| HFrEFmeta | GCST90274766 | CCL20 | Egger | 16 | -0.0973004046908843 | 0.139601890387065 | 0.485812265766694 | 0.907283412997968 | 0.690-1.193 | 16.4778597179029 | 15 | 0.351022775072392 | 0.0164030004003548 | 0.16374715581073 | 96.3091986572494 | 26.3564236381893 | 19.862978204542 | 0.700384028693242 |
| HFrEFmeta | GCST90274766 | CCL20 | IVW_FE | 16 | 0.088355083882712 | 0.0407309258159022 | 0.0300645975165255 | 1.09237593826001 | 1.009-1.183 | 16.4778597179029 | 15 | 0.351022775072392 | 0.0164030004003548 | 0.16374715581073 | 96.3091986572494 | 26.3564236381893 | 19.862978204542 | 0.700384028693242 |
| HFrEFmeta | GCST90274766 | CCL20 | IVW_RE | 16 | 0.088355083882712 | 0.0426902848681685 | 0.0384826389391891 | 1.09237593826001 | 1.005-1.188 | 16.4778597179029 | 15 | 0.351022775072392 | 0.0164030004003548 | 0.16374715581073 | 96.3091986572494 | 26.3564236381893 | 19.862978204542 | 0.700384028693242 |
| HFrEFmeta | GCST90274766 | CCL20 | Simple_mode | 16 | 0.0471367190333499 | 0.095007846910898 | 0.619799160223532 | 1.04826531710381 | 0.870-1.263 | 16.4778597179029 | 15 | 0.351022775072392 | 0.0164030004003548 | 0.16374715581073 | 96.3091986572494 | 26.3564236381893 | 19.862978204542 | 0.700384028693242 |
| HFrEFmeta | GCST90274766 | CCL20 | Weighted_median | 16 | 0.0572665315379599 | 0.0571324659987937 | 0.31617623599964 | 1.05893801316311 | 0.947-1.184 | 16.4778597179029 | 15 | 0.351022775072392 | 0.0164030004003548 | 0.16374715581073 | 96.3091986572494 | 26.3564236381893 | 19.862978204542 | 0.700384028693242 |
| HFrEFmeta | GCST90274766 | CCL20 | Weighted_mode | 16 | 0.049234654496054 | 0.0855355099096178 | 0.564882300947857 | 1.05046681858344 | 0.888-1.242 | 16.4778597179029 | 15 | 0.351022775072392 | 0.0164030004003548 | 0.16374715581073 | 96.3091986572494 | 26.3564236381893 | 19.862978204542 | 0.700384028693242 |
| HFrEFmeta | GCST90274767 | CCL23 | Egger | 13 | 0.0088353931644115 | 0.0363958091299532 | 0.808192462040607 | 1.00887454045957 | 0.939-1.083 | 17.9672049920451 | 12 | 0.116689924618477 | -0.0064392763904565 | 0.311680579035257 | 99.1113413777536 | 105.800134119843 | 19.7771828937802 | 0.909847050368547 |
| HFrEFmeta | GCST90274767 | CCL23 | IVW_FE | 13 | -0.0158601911748017 | 0.0220842682711135 | 0.472654365043422 | 0.984264919358322 | 0.943-1.028 | 17.9672049920451 | 12 | 0.116689924618477 | -0.0064392763904565 | 0.311680579035257 | 99.1113413777536 | 105.800134119843 | 19.7771828937802 | 0.909847050368547 |
| HFrEFmeta | GCST90274767 | CCL23 | IVW_RE | 13 | -0.0158601911748017 | 0.0270229434571774 | 0.557260290144884 | 0.984264919358322 | 0.933-1.038 | 17.9672049920451 | 12 | 0.116689924618477 | -0.0064392763904565 | 0.311680579035257 | 99.1113413777536 | 105.800134119843 | 19.7771828937802 | 0.909847050368547 |
| HFrEFmeta | GCST90274767 | CCL23 | Simple_mode | 13 | -0.0038199386692166 | 0.0735520548382563 | 0.958580348333233 | 0.996187348015319 | 0.862-1.151 | 17.9672049920451 | 12 | 0.116689924618477 | -0.0064392763904565 | 0.311680579035257 | 99.1113413777536 | 105.800134119843 | 19.7771828937802 | 0.909847050368547 |
| HFrEFmeta | GCST90274767 | CCL23 | Weighted_median | 13 | -0.0050444841386809 | 0.0248806168905846 | 0.839332354727737 | 0.994968217904039 | 0.948-1.045 | 17.9672049920451 | 12 | 0.116689924618477 | -0.0064392763904565 | 0.311680579035257 | 99.1113413777536 | 105.800134119843 | 19.7771828937802 | 0.909847050368547 |
| HFrEFmeta | GCST90274767 | CCL23 | Weighted_mode | 13 | -0.0009830714925278 | 0.0250884424779983 | 0.968743500511986 | 0.999017411563946 | 0.951-1.049 | 17.9672049920451 | 12 | 0.116689924618477 | -0.0064392763904565 | 0.311680579035257 | 99.1113413777536 | 105.800134119843 | 19.7771828937802 | 0.909847050368547 |
| HFrEFmeta | GCST90274768 | CCL25 | Egger | 17 | -0.0253581586175173 | 0.0248197764076533 | 0.30692685850884 | 0.974960658926327 | 0.929-1.024 | 27.5708953148795 | 16 | 0.0355574772837957 | -0.0057453127826092 | 0.241430354559195 | 99.519184919853 | 200.413678774267 | 19.6788964893437 | 0.683259257019676 |
| HFrEFmeta | GCST90274768 | CCL25 | IVW_FE | 17 | -0.043155676805124 | 0.0151239772192403 | 0.0043245856906452 | 0.95776227708925 | 0.930-0.987 | 27.5708953148795 | 16 | 0.0355574772837957 | -0.0057453127826092 | 0.241430354559195 | 99.519184919853 | 200.413678774267 | 19.6788964893437 | 0.683259257019676 |
| HFrEFmeta | GCST90274768 | CCL25 | IVW_RE | 17 | -0.043155676805124 | 0.0198532429784411 | 0.0297250891743095 | 0.95776227708925 | 0.921-0.996 | 27.5708953148795 | 16 | 0.0355574772837957 | -0.0057453127826092 | 0.241430354559195 | 99.519184919853 | 200.413678774267 | 19.6788964893437 | 0.683259257019676 |
| HFrEFmeta | GCST90274768 | CCL25 | Simple_mode | 17 | -0.02999170952641 | 0.070092665793746 | 0.668733713827168 | 0.970453579034925 | 0.846-1.113 | 27.5708953148795 | 16 | 0.0355574772837957 | -0.0057453127826092 | 0.241430354559195 | 99.519184919853 | 200.413678774267 | 19.6788964893437 | 0.683259257019676 |
| HFrEFmeta | GCST90274768 | CCL25 | Weighted_median | 17 | -0.0225718078966768 | 0.0174550426613573 | 0.19596276110225 | 0.977681029454286 | 0.945-1.012 | 27.5708953148795 | 16 | 0.0355574772837957 | -0.0057453127826092 | 0.241430354559195 | 99.519184919853 | 200.413678774267 | 19.6788964893437 | 0.683259257019676 |
| HFrEFmeta | GCST90274768 | CCL25 | Weighted_mode | 17 | -0.0221301508394705 | 0.0186263594342507 | 0.2347903514565 | 0.978112924548378 | 0.943-1.014 | 27.5708953148795 | 16 | 0.0355574772837957 | -0.0057453127826092 | 0.241430354559195 | 99.519184919853 | 200.413678774267 | 19.6788964893437 | 0.683259257019676 |
| HFrEFmeta | GCST90274769 | CCL28 | Egger | 8 | -0.58271531284052 | 0.256008099302326 | 0.0228364543005453 | 0.558380129518375 | 0.338-0.922 | 8.96519113122094 | 7 | 0.255164857159982 | 0.0330312279827757 | 0.0430779343446761 | 95.5656026340776 | 21.3064821038198 | 20.0138504155125 | 0.809480219636278 |
| HFrEFmeta | GCST90274769 | CCL28 | IVW_FE | 8 | -0.0826880203368116 | 0.0666614700598725 | 0.214821198385431 | 0.920638322855199 | 0.808-1.049 | 8.96519113122094 | 7 | 0.255164857159982 | 0.0330312279827757 | 0.0430779343446761 | 95.5656026340776 | 21.3064821038198 | 20.0138504155125 | 0.809480219636278 |
| HFrEFmeta | GCST90274769 | CCL28 | IVW_RE | 8 | -0.0826880203368116 | 0.0754406884805043 | 0.27304962170882 | 0.920638322855199 | 0.794-1.067 | 8.96519113122094 | 7 | 0.255164857159982 | 0.0330312279827757 | 0.0430779343446761 | 95.5656026340776 | 21.3064821038198 | 20.0138504155125 | 0.809480219636278 |
| HFrEFmeta | GCST90274769 | CCL28 | Simple_mode | 8 | -0.192738044869562 | 0.139237259528467 | 0.166284405924331 | 0.824697979712837 | 0.628-1.083 | 8.96519113122094 | 7 | 0.255164857159982 | 0.0330312279827757 | 0.0430779343446761 | 95.5656026340776 | 21.3064821038198 | 20.0138504155125 | 0.809480219636278 |
| HFrEFmeta | GCST90274769 | CCL28 | Weighted_median | 8 | -0.137256359260373 | 0.0927842219105172 | 0.139058253205463 | 0.871746717140395 | 0.727-1.046 | 8.96519113122094 | 7 | 0.255164857159982 | 0.0330312279827757 | 0.0430779343446761 | 95.5656026340776 | 21.3064821038198 | 20.0138504155125 | 0.809480219636278 |
| HFrEFmeta | GCST90274769 | CCL28 | Weighted_mode | 8 | -0.192738044869562 | 0.129369461921479 | 0.136269877216095 | 0.824697979712837 | 0.640-1.063 | 8.96519113122094 | 7 | 0.255164857159982 | 0.0330312279827757 | 0.0430779343446761 | 95.5656026340776 | 21.3064821038198 | 20.0138504155125 | 0.809480219636278 |
| HFrEFmeta | GCST90274825 | CCL3 | Egger | 9 | 0.0529767038247464 | 0.0499024508517536 | 0.288414929237618 | 1.05440508122767 | 0.956-1.163 | 13.0782454020321 | 8 | 0.109185641763104 | -5.34725938535683E-05 | 0.995092330090844 | 99.2385929067629 | 135.156502655912 | 20.1515797325377 | 0.809480219636278 |
| HFrEFmeta | GCST90274825 | CCL3 | IVW_FE | 9 | 0.0527482150219903 | 0.0243782460638615 | 0.030484218288206 | 1.05416418899468 | 1.005-1.106 | 13.0782454020321 | 8 | 0.109185641763104 | -5.34725938535683E-05 | 0.995092330090844 | 99.2385929067629 | 135.156502655912 | 20.1515797325377 | 0.809480219636278 |
| HFrEFmeta | GCST90274825 | CCL3 | IVW_RE | 9 | 0.0527482150219903 | 0.0311696699730587 | 0.0905901174790058 | 1.05416418899468 | 0.992-1.121 | 13.0782454020321 | 8 | 0.109185641763104 | -5.34725938535683E-05 | 0.995092330090844 | 99.2385929067629 | 135.156502655912 | 20.1515797325377 | 0.809480219636278 |
| HFrEFmeta | GCST90274825 | CCL3 | Simple_mode | 9 | 0.114248785024308 | 0.0723273592861506 | 0.114196952209289 | 1.12103098591557 | 0.973-1.292 | 13.0782454020321 | 8 | 0.109185641763104 | -5.34725938535683E-05 | 0.995092330090844 | 99.2385929067629 | 135.156502655912 | 20.1515797325377 | 0.809480219636278 |
| HFrEFmeta | GCST90274825 | CCL3 | Weighted_median | 9 | 0.0557330074284679 | 0.0267896715784741 | 0.0374896300927534 | 1.05731535070347 | 1.003-1.114 | 13.0782454020321 | 8 | 0.109185641763104 | -5.34725938535683E-05 | 0.995092330090844 | 99.2385929067629 | 135.156502655912 | 20.1515797325377 | 0.809480219636278 |
| HFrEFmeta | GCST90274825 | CCL3 | Weighted_mode | 9 | 0.0578710828648927 | 0.0266768615059207 | 0.0300571645650888 | 1.05957838909467 | 1.006-1.116 | 13.0782454020321 | 8 | 0.109185641763104 | -5.34725938535683E-05 | 0.995092330090844 | 99.2385929067629 | 135.156502655912 | 20.1515797325377 | 0.809480219636278 |
| HFrEFmeta | GCST90274770 | CCL4 | Egger | 11 | 0.0183802512173687 | 0.0491462371702862 | 0.708410999499205 | 1.01855020771897 | 0.925-1.122 | 13.5829970115665 | 10 | 0.192875913552047 | -0.0067697654487899 | 0.290950418027085 | 98.6668960042269 | 71.0664022624415 | 19.7284027777778 | 0.909847050368547 |

| outcome | gcst | gene | method | n_iv | beta | se | p | OR | OR_95CI | Q | Q_df | Q_p | egger_intercept | egger_intercept_p | I2_GX | mean_F | min_F | FDR |
|---|---|---|---|---|---|---|---|---|---|---|---|---|---|---|---|---|---|---|
| HFrEFmeta | GCST90274770 | CCL4 | IVW_FE | 11 | -0.0191933896740099 | 0.0292571052987434 | 0.511808101107253 | 0.980989630632455 | 0.926-1.039 | 13.5829970115665 | 10 | 0.192875913552047 | -0.0067697654487899 | 0.290950418027085 | 98.6668960042269 | 71.0664022624415 | 19.7284027777778 | 0.909847050368547 |
| HFrEFmeta | GCST90274770 | CCL4 | IVW_RE | 11 | -0.0191933896740099 | 0.0340980197000767 | 0.573510681475248 | 0.980989630632455 | 0.918-1.049 | 13.5829970115665 | 10 | 0.192875913552047 | -0.0067697654487899 | 0.290950418027085 | 98.6668960042269 | 71.0664022624415 | 19.7284027777778 | 0.909847050368547 |
| HFrEFmeta | GCST90274770 | CCL4 | Simple_mode | 11 | -0.107646785734083 | 0.107424315045691 | 0.316309325727697 | 0.897944707303721 | 0.727-1.108 | 13.5829970115665 | 10 | 0.192875913552047 | -0.0067697654487899 | 0.290950418027085 | 98.6668960042269 | 71.0664022624415 | 19.7284027777778 | 0.909847050368547 |
| HFrEFmeta | GCST90274770 | CCL4 | Weighted_median | 11 | -0.0074263215431871 | 0.032737122925068 | 0.820542634295152 | 0.992601185448604 | 0.931-1.058 | 13.5829970115665 | 10 | 0.192875913552047 | -0.0067697654487899 | 0.290950418027085 | 98.6668960042269 | 71.0664022624415 | 19.7284027777778 | 0.909847050368547 |
| HFrEFmeta | GCST90274770 | CCL4 | Weighted_mode | 11 | -0.0028441472874894 | 0.0332215987854412 | 0.931775342898559 | 0.997159893467665 | 0.934-1.064 | 13.5829970115665 | 10 | 0.192875913552047 | -0.0067697654487899 | 0.290950418027085 | 98.6668960042269 | 71.0664022624415 | 19.7284027777778 | 0.909847050368547 |
| HFrEFmeta | GCST90274823 | CCL7 | Egger | 10 | 0.332465492387033 | 0.193155750531338 | 0.0852090773211074 | 1.39440178087772 | 0.955-2.036 | 19.7055156170841 | 9 | 0.0198193351215525 | -0.0289228482225711 | 0.101877161948747 | 95.4483310385079 | 26.3016367073693 | 19.8539960201768 | 0.909847050368547 |
| HFrEFmeta | GCST90274823 | CCL7 | IVW_FE | 10 | 0.0332307927830371 | 0.0456535545679594 | 0.466680563754081 | 1.03378910277498 | 0.945-1.131 | 19.7055156170841 | 9 | 0.0198193351215525 | -0.0289228482225711 | 0.101877161948747 | 95.4483310385079 | 26.3016367073693 | 19.8539960201768 | 0.909847050368547 |
| HFrEFmeta | GCST90274823 | CCL7 | IVW_RE | 10 | 0.0332307927830371 | 0.067553404954889 | 0.622776717262096 | 1.03378910277498 | 0.906-1.180 | 19.7055156170841 | 9 | 0.0198193351215525 | -0.0289228482225711 | 0.101877161948747 | 95.4483310385079 | 26.3016367073693 | 19.8539960201768 | 0.909847050368547 |
| HFrEFmeta | GCST90274823 | CCL7 | Simple_mode | 10 | -0.0298125517963166 | 0.128211645886191 | 0.816129431108655 | 0.970627458870799 | 0.755-1.248 | 19.7055156170841 | 9 | 0.0198193351215525 | -0.0289228482225711 | 0.101877161948747 | 95.4483310385079 | 26.3016367073693 | 19.8539960201768 | 0.909847050368547 |
| HFrEFmeta | GCST90274823 | CCL7 | Weighted_median | 10 | -0.0370605435441738 | 0.0690824356051374 | 0.591634871221485 | 0.963617792746535 | 0.842-1.103 | 19.7055156170841 | 9 | 0.0198193351215525 | -0.0289228482225711 | 0.101877161948747 | 95.4483310385079 | 26.3016367073693 | 19.8539960201768 | 0.909847050368547 |
| HFrEFmeta | GCST90274823 | CCL7 | Weighted_mode | 10 | -0.0411450320103517 | 0.111577740314048 | 0.712309130699835 | 0.95968993409366 | 0.771-1.194 | 19.7055156170841 | 9 | 0.0198193351215525 | -0.0289228482225711 | 0.101877161948747 | 95.4483310385079 | 26.3016367073693 | 19.8539960201768 | 0.909847050368547 |
| HFrEFmeta | GCST90274822 | CCL8 | Egger | 18 | -0.0266756658107893 | 0.0154988224158451 | 0.0852251578284038 | 0.973676987054183 | 0.945-1.004 | 12.2286885714345 | 17 | 0.786095722124999 | 0.0036891346235574 | 0.311091671472173 | 99.537919207683 | 216.113351682873 | 19.662687893843 | 0.809480219636278 |
| HFrEFmeta | GCST90274822 | CCL8 | IVW_FE | 18 | -0.0186664705485677 | 0.013330191469694 | 0.161418932805071 | 0.981506669037445 | 0.956-1.007 | 12.2286885714345 | 17 | 0.786095722124999 | 0.0036891346235574 | 0.311091671472173 | 99.537919207683 | 216.113351682873 | 19.662687893843 | 0.809480219636278 |
| HFrEFmeta | GCST90274822 | CCL8 | IVW_RE | 18 | -0.0186664705485677 | 0.013330191469694 | 0.161418932805071 | 0.981506669037445 | 0.956-1.007 | 12.2286885714345 | 17 | 0.786095722124999 | 0.0036891346235574 | 0.311091671472173 | 99.537919207683 | 216.113351682873 | 19.662687893843 | 0.809480219636278 |
| HFrEFmeta | GCST90274822 | CCL8 | Simple_mode | 18 | -0.0356011832213943 | 0.0688525240022337 | 0.605111262566095 | 0.965025084943028 | 0.843-1.104 | 12.2286885714345 | 17 | 0.786095722124999 | 0.0036891346235574 | 0.311091671472173 | 99.537919207683 | 216.113351682873 | 19.662687893843 | 0.809480219636278 |
| HFrEFmeta | GCST90274822 | CCL8 | Weighted_median | 18 | -0.0218298205532586 | 0.0139838619400858 | 0.118506675523934 | 0.978406725599424 | 0.952-1.006 | 12.2286885714345 | 17 | 0.786095722124999 | 0.0036891346235574 | 0.311091671472173 | 99.537919207683 | 216.113351682873 | 19.662687893843 | 0.809480219636278 |
| HFrEFmeta | GCST90274822 | CCL8 | Weighted_mode | 18 | -0.0225964669901115 | 0.0141690227227778 | 0.110761552561321 | 0.977656921023678 | 0.951-1.005 | 12.2286885714345 | 17 | 0.786095722124999 | 0.0036891346235574 | 0.311091671472173 | 99.537919207683 | 216.113351682873 | 19.662687893843 | 0.809480219636278 |
| HFrEFmeta | GCST90274771 | CD244 | Egger | 12 | 0.0546191659862379 | 0.0678236529068553 | 0.420639961424058 | 1.05613832468022 | 0.925-1.206 | 9.77134109023111 | 11 | 0.551065041489367 | -0.0011301736687863 | 0.86751583915922 | 98.0550888907843 | 48.6540500857266 | 19.5443555267199 | 0.809480219636278 |
| HFrEFmeta | GCST90274771 | CD244 | IVW_FE | 12 | 0.0448960853727737 | 0.0346800747983566 | 0.19546561183529 | 1.04591916796103 | 0.977-1.119 | 9.77134109023111 | 11 | 0.551065041489367 | -0.0011301736687863 | 0.86751583915922 | 98.0550888907843 | 48.6540500857266 | 19.5443555267199 | 0.809480219636278 |
| HFrEFmeta | GCST90274771 | CD244 | IVW_RE | 12 | 0.0448960853727737 | 0.0346800747983566 | 0.19546561183529 | 1.04591916796103 | 0.977-1.119 | 9.77134109023111 | 11 | 0.551065041489367 | -0.0011301736687863 | 0.86751583915922 | 98.0550888907843 | 48.6540500857266 | 19.5443555267199 | 0.809480219636278 |
| HFrEFmeta | GCST90274771 | CD244 | Simple_mode | 12 | 0.0405501985550264 | 0.0819515815309169 | 0.62073651471765 | 1.04138358434161 | 0.887-1.223 | 9.77134109023111 | 11 | 0.551065041489367 | -0.0011301736687863 | 0.86751583915922 | 98.0550888907843 | 48.6540500857266 | 19.5443555267199 | 0.809480219636278 |
| HFrEFmeta | GCST90274771 | CD244 | Weighted_median | 12 | 0.0679104041123916 | 0.0428474173755465 | 0.112980930163652 | 1.07026941244491 | 0.984-1.164 | 9.77134109023111 | 11 | 0.551065041489367 | -0.0011301736687863 | 0.86751583915922 | 98.0550888907843 | 48.6540500857266 | 19.5443555267199 | 0.809480219636278 |
| HFrEFmeta | GCST90274771 | CD244 | Weighted_mode | 12 | 0.0730509296261179 | 0.045071846494421 | 0.105067769699766 | 1.07578532486391 | 0.985-1.175 | 9.77134109023111 | 11 | 0.551065041489367 | -0.0011301736687863 | 0.86751583915922 | 98.0550888907843 | 48.6540500857266 | 19.5443555267199 | 0.809480219636278 |
| HFrEFmeta | GCST90274832 | CD274 | Egger | 17 | 0.122395198100114 | 0.0787731947532075 | 0.120239981737599 | 1.13020066668993 | 0.969-1.319 | 17.6143657343009 | 16 | 0.346957126350009 | -0.0115365159930104 | 0.087368474811139 | 96.6639255841576 | 28.2121148288008 | 19.7790858725762 | 0.98128991689426 |
| HFrEFmeta | GCST90274832 | CD274 | IVW_FE | 17 | 0.0018180466677066 | 0.0350701136350912 | 0.958655910871985 | 1.00181970031653 | 0.935-1.073 | 17.6143657343009 | 16 | 0.346957126350009 | -0.0115365159930104 | 0.087368474811139 | 96.6639255841576 | 28.2121148288008 | 19.7790858725762 | 0.98128991689426 |
| HFrEFmeta | GCST90274832 | CD274 | IVW_RE | 17 | 0.0018180466677066 | 0.0367968537379264 | 0.960594418859118 | 1.00181970031653 | 0.932-1.077 | 17.6143657343009 | 16 | 0.346957126350009 | -0.0115365159930104 | 0.087368474811139 | 96.6639255841576 | 28.2121148288008 | 19.7790858725762 | 0.98128991689426 |
| HFrEFmeta | GCST90274832 | CD274 | Simple_mode | 17 | 0.0931862919576235 | 0.099785325095828 | 0.350372142542675 | 1.09766620260788 | 0.903-1.335 | 17.6143657343009 | 16 | 0.346957126350009 | -0.0115365159930104 | 0.087368474811139 | 96.6639255841576 | 28.2121148288008 | 19.7790858725762 | 0.98128991689426 |
| HFrEFmeta | GCST90274832 | CD274 | Weighted_median | 17 | 0.0685173358980748 | 0.0510228377264918 | 0.179312181842447 | 1.07091919013598 | 0.969-1.184 | 17.6143657343009 | 16 | 0.346957126350009 | -0.0115365159930104 | 0.087368474811139 | 96.6639255841576 | 28.2121148288008 | 19.7790858725762 | 0.98128991689426 |
| HFrEFmeta | GCST90274832 | CD274 | Weighted_mode | 17 | 0.097091962960482 | 0.0687953534962235 | 0.15815154511857 | 1.10196170862247 | 0.963-1.261 | 17.6143657343009 | 16 | 0.346957126350009 | -0.0115365159930104 | 0.087368474811139 | 96.6639255841576 | 28.2121148288008 | 19.7790858725762 | 0.98128991689426 |
| HFrEFmeta | GCST90274772 | CD40LG | Egger | 8 | 0.0141817541100183 | 0.0417562971252805 | 0.734134048092159 | 1.01428279225253 | 0.935-1.101 | 12.1163308965394 | 7 | 0.0967975822699641 | -0.0037537001967013 | 0.623194545562682 | 99.436098707827 | 181.00721093661 | 19.6230149388864 | 0.98128991689426 |
| HFrEFmeta | GCST90274772 | CD40LG | IVW_FE | 8 | 0.0007045107381146 | 0.0225959011421596 | 0.975127029586448 | 1.00070475896409 | 0.957-1.046 | 12.1163308965394 | 7 | 0.0967975822699641 | -0.0037537001967013 | 0.623194545562682 | 99.436098707827 | 181.00721093661 | 19.6230149388864 | 0.98128991689426 |
| HFrEFmeta | GCST90274772 | CD40LG | IVW_RE | 8 | 0.0007045107381146 | 0.0297280353474864 | 0.981093078551867 | 1.00070475896409 | 0.944-1.061 | 12.1163308965394 | 7 | 0.0967975822699641 | -0.0037537001967013 | 0.623194545562682 | 99.436098707827 | 181.00721093661 | 19.6230149388864 | 0.98128991689426 |
| HFrEFmeta | GCST90274772 | CD40LG | Simple_mode | 8 | -0.0481060574252334 | 0.0745974221533793 | 0.519007804556126 | 0.953032705522464 | 0.823-1.103 | 12.1163308965394 | 7 | 0.0967975822699641 | -0.0037537001967013 | 0.623194545562682 | 99.436098707827 | 181.00721093661 | 19.6230149388864 | 0.98128991689426 |
| HFrEFmeta | GCST90274772 | CD40LG | Weighted_median | 8 | 0.0083076179369668 | 0.0235162588798451 | 0.723885104356237 | 1.00834222195413 | 0.963-1.056 | 12.1163308965394 | 7 | 0.0967975822699641 | -0.0037537001967013 | 0.623194545562682 | 99.436098707827 | 181.00721093661 | 19.6230149388864 | 0.98128991689426 |
| HFrEFmeta | GCST90274772 | CD40LG | Weighted_mode | 8 | 0.0091056856382634 | 0.0247033562107998 | 0.712425034340643 | 1.00914726851143 | 0.961-1.059 | 12.1163308965394 | 7 | 0.0967975822699641 | -0.0037537001967013 | 0.623194545562682 | 99.436098707827 | 181.00721093661 | 19.6230149388864 | 0.98128991689426 |
| HFrEFmeta | GCST90274773 | CD5 | Egger | 8 | -0.0188585920205103 | 0.211313683793861 | 0.928887570596323 | 0.981318118644338 | 0.649-1.485 | 12.6512466572899 | 7 | 0.0810755738625565 | 0.0106849913453805 | 0.565502386191199 | 97.1414721936665 | 31.544735215018 | 19.8276966892132 | 0.809480219636278 |
| HFrEFmeta | GCST90274773 | CD5 | IVW_FE | 8 | 0.0950810433854871 | 0.0517154776287467 | 0.0659826764807994 | 1.099747978814 | 0.994-1.217 | 12.6512466572899 | 7 | 0.0810755738625565 | 0.0106849913453805 | 0.565502386191199 | 97.1414721936665 | 31.544735215018 | 19.8276966892132 | 0.809480219636278 |
| HFrEFmeta | GCST90274773 | CD5 | IVW_RE | 8 | 0.0950810433854871 | 0.0695245492067461 | 0.171440605410207 | 1.099747978814 | 0.960-1.260 | 12.6512466572899 | 7 | 0.0810755738625565 | 0.0106849913453805 | 0.565502386191199 | 97.1414721936665 | 31.544735215018 | 19.8276966892132 | 0.809480219636278 |
| HFrEFmeta | GCST90274773 | CD5 | Simple_mode | 8 | 0.233706693999455 | 0.138315253947898 | 0.0910917162475308 | 1.26327391204501 | 0.963-1.657 | 12.6512466572899 | 7 | 0.0810755738625565 | 0.0106849913453805 | 0.565502386191199 | 97.1414721936665 | 31.544735215018 | 19.8276966892132 | 0.809480219636278 |
| HFrEFmeta | GCST90274773 | CD5 | Weighted_median | 8 | 0.114541402038694 | 0.0723320253204464 | 0.11329608636049 | 1.12135906665437 | 0.973-1.292 | 12.6512466572899 | 7 | 0.0810755738625565 | 0.0106849913453805 | 0.565502386191199 | 97.1414721936665 | 31.544735215018 | 19.8276966892132 | 0.809480219636278 |
| HFrEFmeta | GCST90274773 | CD5 | Weighted_mode | 8 | 0.128703749487198 | 0.0894392869017304 | 0.150148572539444 | 1.13735313280243 | 0.954-1.355 | 12.6512466572899 | 7 | 0.0810755738625565 | 0.0106849913453805 | 0.565502386191199 | 97.1414721936665 | 31.544735215018 | 19.8276966892132 | 0.809480219636278 |
| HFrEFmeta | GCST90274774 | CD6 | Egger | 8 | -0.0387729481870446 | 0.0255570945077745 | 0.129238671527226 | 0.961969101180705 | 0.915-1.011 | 8.27957112793177 | 7 | 0.308588401107869 | 0.0076404559729106 | 0.210849191970673 | 99.6512479386142 | 305.983646820265 | 20.4427642632771 | 0.822602395868315 |
| HFrEFmeta | GCST90274774 | CD6 | IVW_FE | 8 | -0.0182302344084566 | 0.0187225683581841 | 0.330203671036331 | 0.981934931123148 | 0.947-1.019 | 8.27957112793177 | 7 | 0.308588401107869 | 0.0076404559729106 | 0.210849191970673 | 99.6512479386142 | 305.983646820265 | 20.4427642632771 | 0.822602395868315 |
| HFrEFmeta | GCST90274774 | CD6 | IVW_RE | 8 | -0.0182302344084566 | 0.0203619949604659 | 0.370623057479131 | 0.981934931123148 | 0.944-1.022 | 8.27957112793177 | 7 | 0.308588401107869 | 0.0076404559729106 | 0.210849191970673 | 99.6512479386142 | 305.983646820265 | 20.4427642632771 | 0.822602395868315 |
| HFrEFmeta | GCST90274774 | CD6 | Simple_mode | 8 | 0.130873947632401 | 0.0729482780968886 | 0.0728028054019005 | 1.13982409473038 | 0.988-1.315 | 8.27957112793177 | 7 | 0.308588401107869 | 0.0076404559729106 | 0.210849191970673 | 99.6512479386142 | 305.983646820265 | 20.4427642632771 | 0.822602395868315 |
| HFrEFmeta | GCST90274774 | CD6 | Weighted_median | 8 | -0.0250085299684287 | 0.0195930078455353 | 0.201813890183578 | 0.975301592701057 | 0.939-1.013 | 8.27957112793177 | 7 | 0.308588401107869 | 0.0076404559729106 | 0.210849191970673 | 99.6512479386142 | 305.983646820265 | 20.4427642632771 | 0.822602395868315 |
| HFrEFmeta | GCST90274774 | CD6 | Weighted_mode | 8 | -0.025758968800216 | 0.0194456957044154 | 0.185283373617754 | 0.974569963069168 | 0.938-1.012 | 8.27957112793177 | 7 | 0.308588401107869 | 0.0076404559729106 | 0.210849191970673 | 99.6512479386142 | 305.983646820265 | 20.4427642632771 | 0.822602395868315 |
| HFrEFmeta | GCST90274775 | CDCP1 | Egger | 17 | 0.0221808069576105 | 0.0577995743947976 | 0.701160924979972 | 1.02242862996922 | 0.913-1.145 | 18.0449159513463 | 16 | 0.321273344542425 | -0.0003122592283606 | 0.958324686816802 | 98.4709973922313 | 61.7619933778931 | 20.1307071814551 | 0.909847050368547 |
| HFrEFmeta | GCST90274775 | CDCP1 | IVW_FE | 17 | 0.0196187719200693 | 0.0279110867711668 | 0.482116529794321 | 1.01981248475474 | 0.966-1.077 | 18.0449159513463 | 16 | 0.321273344542425 | -0.0003122592283606 | 0.958324686816802 | 98.4709973922313 | 61.7619933778931 | 20.1307071814551 | 0.909847050368547 |
| HFrEFmeta | GCST90274775 | CDCP1 | IVW_RE | 17 | 0.0196187719200693 | 0.0296410911822082 | 0.508049719867643 | 1.01981248475474 | 0.962-1.081 | 18.0449159513463 | 16 | 0.321273344542425 | -0.0003122592283606 | 0.958324686816802 | 98.4709973922313 | 61.7619933778931 | 20.1307071814551 | 0.909847050368547 |
| HFrEFmeta | GCST90274775 | CDCP1 | Simple_mode | 17 | 0.0253444953121778 | 0.0707484158475606 | 0.720168127722419 | 1.02566839762461 | 0.893-1.178 | 18.0449159513463 | 16 | 0.321273344542425 | -0.0003122592283606 | 0.958324686816802 | 98.4709973922313 | 61.7619933778931 | 20.1307071814551 | 0.909847050368547 |
| HFrEFmeta | GCST90274775 | CDCP1 | Weighted_median | 17 | 0.0284895893300091 | 0.0389997594206469 | 0.465080459930224 | 1.02889929924771 | 0.953-1.111 | 18.0449159513463 | 16 | 0.321273344542425 | -0.0003122592283606 | 0.958324686816802 | 98.4709973922313 | 61.7619933778931 | 20.1307071814551 | 0.909847050368547 |
| HFrEFmeta | GCST90274775 | CDCP1 | Weighted_mode | 17 | 0.0277643260059606 | 0.0362427524223218 | 0.443637268141727 | 1.02815334686048 | 0.958-1.104 | 18.0449159513463 | 16 | 0.321273344542425 | -0.0003122592283606 | 0.958324686816802 | 98.4709973922313 | 61.7619933778931 | 20.1307071814551 | 0.909847050368547 |
| HFrEFmeta | GCST90274776 | CSF1 | Egger | 14 | -0.22426435030531 | 0.116533388690136 | 0.0542964071120375 | 0.799103863095599 | 0.636-1.004 | 21.6246398888178 | 13 | 0.0614576498030383 | 0.019285551549876 | 0.0564858705074518 | 97.2092799304081 | 34.4548857054057 | 19.5915076592314 | 0.95419752608832 |
| HFrEFmeta | GCST90274776 | CSF1 | IVW_FE | 14 | -0.020039366262348 | 0.0391034687535529 | 0.608321903028242 | 0.980160087308127 | 0.908-1.058 | 21.6246398888178 | 13 | 0.0614576498030383 | 0.019285551549876 | 0.0564858705074518 | 97.2092799304081 | 34.4548857054057 | 19.5915076592314 | 0.95419752608832 |
| HFrEFmeta | GCST90274776 | CSF1 | IVW_RE | 14 | -0.020039366262348 | 0.0504333770688149 | 0.691114294980561 | 0.980160087308127 | 0.888-1.082 | 21.6246398888178 | 13 | 0.0614576498030383 | 0.019285551549876 | 0.0564858705074518 | 97.2092799304081 | 34.4548857054057 | 19.5915076592314 | 0.95419752608832 |
| HFrEFmeta | GCST90274776 | CSF1 | Simple_mode | 14 | 0.130570563689198 | 0.112213834881989 | 0.244591407046411 | 1.1394783428524 | 0.915-1.420 | 21.6246398888178 | 13 | 0.0614576498030383 | 0.019285551549876 | 0.0564858705074518 | 97.2092799304081 | 34.4548857054057 | 19.5915076592314 | 0.95419752608832 |
| HFrEFmeta | GCST90274776 | CSF1 | Weighted_median | 14 | -0.0300085545404188 | 0.0547706018395563 | 0.583763806083565 | 0.970437231868476 | 0.872-1.080 | 21.6246398888178 | 13 | 0.0614576498030383 | 0.019285551549876 | 0.0564858705074518 | 97.2092799304081 | 34.4548857054057 | 19.5915076592314 | 0.95419752608832 |
| HFrEFmeta | GCST90274776 | CSF1 | Weighted_mode | 14 | -0.0295382135792396 | 0.0587714298852788 | 0.615249203578656 | 0.970893775606071 | 0.865-1.089 | 21.6246398888178 | 13 | 0.0614576498030383 | 0.019285551549876 | 0.0564858705074518 | 97.2092799304081 | 34.4548857054057 | 19.5915076592314 | 0.95419752608832 |
| HFrEFmeta | GCST90274777 | CST5 | Egger | 23 | 0.156867771623315 | 0.0977639452639283 | 0.10859144601111 | 1.16984091750801 | 0.966-1.417 | 33.7043487357662 | 22 | 0.052629356482512 | -0.0114507311531581 | 0.130434918926287 | 95.8444668608552 | 32.9520974486141 | 19.5588176949018 | 0.909847050368547 |
| HFrEFmeta | GCST90274777 | CST5 | IVW_FE | 23 | 0.0200046625848182 | 0.030749674172569 | 0.515327312931446 | 1.02020609681312 | 0.961-1.084 | 33.7043487357662 | 22 | 0.052629356482512 | -0.0114507311531581 | 0.130434918926287 | 95.8444668608552 | 32.9520974486141 | 19.5588176949018 | 0.909847050368547 |
| HFrEFmeta | GCST90274777 | CST5 | IVW_RE | 23 | 0.0200046625848182 | 0.038060294793117 | 0.59916302271168 | 1.02020609681312 | 0.947-1.099 | 33.7043487357662 | 22 | 0.052629356482512 | -0.0114507311531581 | 0.130434918926287 | 95.8444668608552 | 32.9520974486141 | 19.5588176949018 | 0.909847050368547 |
| HFrEFmeta | GCST90274777 | CST5 | Simple_mode | 23 | 0.0405188632658391 | 0.0830392759813383 | 0.625586549240157 | 1.0413509527971 | 0.885-1.225 | 33.7043487357662 | 22 | 0.052629356482512 | -0.0114507311531581 | 0.130434918926287 | 95.8444668608552 | 32.9520974486141 | 19.5588176949018 | 0.909847050368547 |
| HFrEFmeta | GCST90274777 | CST5 | Weighted_median | 23 | 0.0012253379244723 | 0.0480476072935174 | 0.979654091019449 | 1.00122608895771 | 0.911-1.100 | 33.7043487357662 | 22 | 0.052629356482512 | -0.0114507311531581 | 0.130434918926287 | 95.8444668608552 | 32.9520974486141 | 19.5588176949018 | 0.909847050368547 |
| HFrEFmeta | GCST90274777 | CST5 | Weighted_mode | 23 | 0.0172252207601749 | 0.0678640164915861 | 0.799634893709061 | 1.01737443036692 | 0.891-1.162 | 33.7043487357662 | 22 | 0.052629356482512 | -0.0114507311531581 | 0.130434918926287 | 95.8444668608552 | 32.9520974486141 | 19.5588176949018 | 0.909847050368547 |
| HFrEFmeta | GCST90274778 | CX3CL1 | Egger | 16 | -0.133233920896778 | 0.203717123961489 | 0.513102565284363 | 0.87526032647974 | 0.587-1.305 | 31.7433477402339 | 15 | 0.0069762561899073 | 0.0086515051384341 | 0.60836083014693 | 96.4119049882937 | 26.4925434548713 | 19.6870388740778 | 0.909847050368547 |
| HFrEFmeta | GCST90274778 | CX3CL1 | IVW_FE | 16 | -0.0332631586611219 | 0.0393011253090265 | 0.397348281159304 | 0.967283976936391 | 0.896-1.045 | 31.7433477402339 | 15 | 0.0069762561899073 | 0.0086515051384341 | 0.60836083014693 | 96.4119049882937 | 26.4925434548713 | 19.6870388740778 | 0.909847050368547 |
| HFrEFmeta | GCST90274778 | CX3CL1 | IVW_RE | 16 | -0.0332631586611219 | 0.0571723073221436 | 0.56069774829514 | 0.967283976936391 | 0.865-1.082 | 31.7433477402339 | 15 | 0.0069762561899073 | 0.0086515051384341 | 0.60836083014693 | 96.4119049882937 | 26.4925434548713 | 19.6870388740778 | 0.909847050368547 |
| HFrEFmeta | GCST90274778 | CX3CL1 | Simple_mode | 16 | 0.0960889644020541 | 0.0952596026297018 | 0.313115493911123 | 1.10085699672211 | 0.913-1.327 | 31.7433477402339 | 15 | 0.0069762561899073 | 0.0086515051384341 | 0.60836083014693 | 96.4119049882937 | 26.4925434548713 | 19.6870388740778 | 0.909847050368547 |
| HFrEFmeta | GCST90274778 | CX3CL1 | Weighted_median | 16 | 0.0424894399394311 | 0.0594771364234569 | 0.474990539206675 | 1.0434050378951 | 0.929-1.172 | 31.7433477402339 | 15 | 0.0069762561899073 | 0.0086515051384341 | 0.60836083014693 | 96.4119049882937 | 26.4925434548713 | 19.6870388740778 | 0.909847050368547 |
| HFrEFmeta | GCST90274778 | CX3CL1 | Weighted_mode | 16 | 0.0843303257494488 | 0.0925060522895254 | 0.361969027363944 | 1.0879882249832 | 0.908-1.304 | 31.7433477402339 | 15 | 0.0069762561899073 | 0.0086515051384341 | 0.60836083014693 | 96.4119049882937 | 26.4925434548713 | 19.6870388740778 | 0.909847050368547 |
| HFrEFmeta | GCST90274779 | CXCL1 | Egger | 10 | 0.0296672782374979 | 0.0521394127616472 | 0.56935675980554 | 1.03011173633608 | 0.930-1.141 | 10.1554248243648 | 9 | 0.338049928667096 | 0.0053418232323993 | 0.446862419140226 | 98.7267467331011 | 74.2515634905435 | 19.8594595051379 | 0.809480219636278 |
| HFrEFmeta | GCST90274779 | CXCL1 | IVW_FE | 10 | 0.0600368446219815 | 0.0308200882578261 | 0.0514176315776771 | 1.06187567023227 | 1.000-1.128 | 10.1554248243648 | 9 | 0.338049928667096 | 0.0053418232323993 | 0.446862419140226 | 98.7267467331011 | 74.2515634905435 | 19.8594595051379 | 0.809480219636278 |
| HFrEFmeta | GCST90274779 | CXCL1 | IVW_RE | 10 | 0.0600368446219815 | 0.0327387181563463 | 0.0666810422274653 | 1.06187567023227 | 0.996-1.132 | 10.1554248243648 | 9 | 0.338049928667096 | 0.0053418232323993 | 0.446862419140226 | 98.7267467331011 | 74.2515634905435 | 19.8594595051379 | 0.809480219636278 |
| HFrEFmeta | GCST90274779 | CXCL1 | Simple_mode | 10 | 0.111615489719077 | 0.0829118722571887 | 0.178239863301528 | 1.11808286362522 | 0.950-1.315 | 10.1554248243648 | 9 | 0.338049928667096 | 0.0053418232323993 | 0.446862419140226 | 98.7267467331011 | 74.2515634905435 | 19.8594595051379 | 0.809480219636278 |
| HFrEFmeta | GCST90274779 | CXCL1 | Weighted_median | 10 | 0.0527282324392827 | 0.0349216775446174 | 0.131069004704571 | 1.05414312428205 | 0.984-1.129 | 10.1554248243648 | 9 | 0.338049928667096 | 0.0053418232323993 | 0.446862419140226 | 98.7267467331011 | 74.2515634905435 | 19.8594595051379 | 0.809480219636278 |
| HFrEFmeta | GCST90274779 | CXCL1 | Weighted_mode | 10 | 0.0560920159279889 | 0.0352282567737013 | 0.111329664261344 | 1.05769500404636 | 0.987-1.133 | 10.1554248243648 | 9 | 0.338049928667096 | 0.0053418232323993 | 0.446862419140226 | 98.7267467331011 | 74.2515634905435 | 19.8594595051379 | 0.809480219636278 |
| HFrEFmeta | GCST90274780 | CXCL10 | Egger | 9 | -0.124749381134828 | 0.221389391766098 | 0.573105348771609 | 0.882718100673889 | 0.572-1.362 | 11.0242384682719 | 8 | 0.200329592757126 | 0.0110415732626253 | 0.488872256550389 | 96.4708275170238 | 25.2022885043302 | 20.3226456815817 | 0.95419752608832 |
| HFrEFmeta | GCST90274780 | CXCL10 | IVW_FE | 9 | 0.0209301837366124 | 0.0565154616491182 | 0.71112590863384 | 1.02115075621861 | 0.914-1.141 | 11.0242384682719 | 8 | 0.200329592757126 | 0.0110415732626253 | 0.488872256550389 | 96.4708275170238 | 25.2022885043302 | 20.3226456815817 | 0.95419752608832 |

| outcome | gcst | gene | method | n_iv | beta | se | p | OR | OR_95CI | Q | Q_df | Q_p | egger_intercept | egger_intercept_p | I2_GX | mean_F | min_F | FDR |
|---|---|---|---|---|---|---|---|---|---|---|---|---|---|---|---|---|---|---|
| HFrEFmeta | GCST90274780 | CXCL10 | IVW_RE | 9 | 0.0209301837366124 | 0.06634322597703 | 0.752394684513273 | 1.02115075621861 | 0.897-1.163 | 11.0242384682719 | 8 | 0.200329592757126 | 0.0110415732626253 | 0.488872256550389 | 96.4708275170238 | 25.2022885043302 | 20.3226456815817 | 0.95419752608832 |
| HFrEFmeta | GCST90274780 | CXCL10 | Simple_mode | 9 | -0.11947436268666 | 0.157872713412554 | 0.449183762005162 | 0.887386757739788 | 0.651-1.209 | 11.0242384682719 | 8 | 0.200329592757126 | 0.0110415732626253 | 0.488872256550389 | 96.4708275170238 | 25.2022885043302 | 20.3226456815817 | 0.95419752608832 |
| HFrEFmeta | GCST90274780 | CXCL10 | Weighted_median | 9 | -0.0103827229792951 | 0.0782272675732968 | 0.894410780755283 | 0.9896709914276 | 0.849-1.154 | 11.0242384682719 | 8 | 0.200329592757126 | 0.0110415732626253 | 0.488872256550389 | 96.4708275170238 | 25.2022885043302 | 20.3226456815817 | 0.95419752608832 |
| HFrEFmeta | GCST90274780 | CXCL10 | Weighted_mode | 9 | -0.11455423985772 | 0.124329993284403 | 0.356855968091633 | 0.891763567977287 | 0.699-1.138 | 11.0242384682719 | 8 | 0.200329592757126 | 0.0110415732626253 | 0.488872256550389 | 96.4708275170238 | 25.2022885043302 | 20.3226456815817 | 0.95419752608832 |
| HFrEFmeta | GCST90274781 | CXCL11 | Egger | 16 | 0.0894763019377208 | 0.089497721866273 | 0.317426345802891 | 1.09360141677078 | 0.918-1.303 | 15.2702309659005 | 15 | 0.432132854990668 | -0.0104546665774172 | 0.189582768130543 | 97.166556109927 | 35.6122933278302 | 19.7368986831497 | 0.909847050368547 |
| HFrEFmeta | GCST90274781 | CXCL11 | IVW_FE | 16 | -0.0181942182609086 | 0.0356807635311498 | 0.610109800698133 | 0.981970297273382 | 0.916-1.053 | 15.2702309659005 | 15 | 0.432132854990668 | -0.0104546665774172 | 0.189582768130543 | 97.166556109927 | 35.6122933278302 | 19.7368986831497 | 0.909847050368547 |
| HFrEFmeta | GCST90274781 | CXCL11 | IVW_RE | 16 | -0.0181942182609086 | 0.0360007304540156 | 0.613288664834328 | 0.981970297273382 | 0.915-1.054 | 15.2702309659005 | 15 | 0.432132854990668 | -0.0104546665774172 | 0.189582768130543 | 97.166556109927 | 35.6122933278302 | 19.7368986831497 | 0.909847050368547 |
| HFrEFmeta | GCST90274781 | CXCL11 | Simple_mode | 16 | 0.048538636137943 | 0.0942684807532971 | 0.606624417631055 | 1.04973592877899 | 0.873-1.263 | 15.2702309659005 | 15 | 0.432132854990668 | -0.0104546665774172 | 0.189582768130543 | 97.166556109927 | 35.6122933278302 | 19.7368986831497 | 0.909847050368547 |
| HFrEFmeta | GCST90274781 | CXCL11 | Weighted_median | 16 | 0.0367567681243976 | 0.0487816801097863 | 0.45115231688605 | 1.03744065151178 | 0.943-1.142 | 15.2702309659005 | 15 | 0.432132854990668 | -0.0104546665774172 | 0.189582768130543 | 97.166556109927 | 35.6122933278302 | 19.7368986831497 | 0.909847050368547 |
| HFrEFmeta | GCST90274781 | CXCL11 | Weighted_mode | 16 | 0.048538636137943 | 0.0575315586973075 | 0.398844256373592 | 1.04973592877899 | 0.938-1.175 | 15.2702309659005 | 15 | 0.432132854990668 | -0.0104546665774172 | 0.189582768130543 | 97.166556109927 | 35.6122933278302 | 19.7368986831497 | 0.909847050368547 |
| HFrEFmeta | GCST90274782 | CXCL5 | Egger | 10 | -0.0105353091798834 | 0.044872804902542 | 0.814378245386795 | 0.989519992811631 | 0.906-1.080 | 11.2707084142249 | 9 | 0.257608732029068 | 0.0002455327964546 | 0.970393315584153 | 99.1414147021198 | 104.906917588719 | 19.6788964893437 | 0.95419752608832 |
| HFrEFmeta | GCST90274782 | CXCL5 | IVW_FE | 10 | -0.0093637711902048 | 0.0268728014696536 | 0.727503836078413 | 0.990679932398734 | 0.940-1.044 | 11.2707084142249 | 9 | 0.257608732029068 | 0.0002455327964546 | 0.970393315584153 | 99.1414147021198 | 104.906917588719 | 19.6788964893437 | 0.95419752608832 |
| HFrEFmeta | GCST90274782 | CXCL5 | IVW_RE | 10 | -0.0093637711902048 | 0.0300723450671086 | 0.755515689856831 | 0.990679932398734 | 0.934-1.051 | 11.2707084142249 | 9 | 0.257608732029068 | 0.0002455327964546 | 0.970393315584153 | 99.1414147021198 | 104.906917588719 | 19.6788964893437 | 0.95419752608832 |
| HFrEFmeta | GCST90274782 | CXCL5 | Simple_mode | 10 | 0.0455099280490514 | 0.0728343252721862 | 0.532074919097373 | 1.04656139487523 | 0.907-1.207 | 11.2707084142249 | 9 | 0.257608732029068 | 0.0002455327964546 | 0.970393315584153 | 99.1414147021198 | 104.906917588719 | 19.6788964893437 | 0.95419752608832 |
| HFrEFmeta | GCST90274782 | CXCL5 | Weighted_median | 10 | -0.010997576812874 | 0.0303142581033995 | 0.716765037361122 | 0.989062675456407 | 0.932-1.050 | 11.2707084142249 | 9 | 0.257608732029068 | 0.0002455327964546 | 0.970393315584153 | 99.1414147021198 | 104.906917588719 | 19.6788964893437 | 0.95419752608832 |
| HFrEFmeta | GCST90274782 | CXCL5 | Weighted_mode | 10 | -0.004391054276955 | 0.0294119500578576 | 0.88132093578327 | 0.995618572306439 | 0.940-1.055 | 11.2707084142249 | 9 | 0.257608732029068 | 0.0002455327964546 | 0.970393315584153 | 99.1414147021198 | 104.906917588719 | 19.6788964893437 | 0.95419752608832 |
| HFrEFmeta | GCST90274783 | CXCL6 | Egger | 7 | -0.14208546843789 | 0.363491321393096 | 0.695877842681029 | 0.867547105421275 | 0.425-1.769 | 8.97499489006482 | 6 | 0.17498923222756 | 0.0131007241261471 | 0.643255269145744 | 96.540633136031 | 24.954107839007 | 19.5275116257295 | 0.95419752608832 |
| HFrEFmeta | GCST90274783 | CXCL6 | IVW_FE | 7 | 0.0220372833637111 | 0.061711609780243 | 0.72101612552743 | 1.02228189786775 | 0.906-1.154 | 8.97499489006482 | 6 | 0.17498923222756 | 0.0131007241261471 | 0.643255269145744 | 96.540633136031 | 24.954107839007 | 19.5275116257295 | 0.95419752608832 |
| HFrEFmeta | GCST90274783 | CXCL6 | IVW_RE | 7 | 0.0220372833637111 | 0.0754759095177578 | 0.770303665159616 | 1.02228189786775 | 0.882-1.185 | 8.97499489006482 | 6 | 0.17498923222756 | 0.0131007241261471 | 0.643255269145744 | 96.540633136031 | 24.954107839007 | 19.5275116257295 | 0.95419752608832 |
| HFrEFmeta | GCST90274783 | CXCL6 | Simple_mode | 7 | 0.0208629084554844 | 0.124765615513845 | 0.867199456711553 | 1.02108206032521 | 0.800-1.304 | 8.97499489006482 | 6 | 0.17498923222756 | 0.0131007241261471 | 0.643255269145744 | 96.540633136031 | 24.954107839007 | 19.5275116257295 | 0.95419752608832 |
| HFrEFmeta | GCST90274783 | CXCL6 | Weighted_median | 7 | 0.02950715809822 | 0.0835091356572259 | 0.723833201334163 | 1.02994680790592 | 0.874-1.213 | 8.97499489006482 | 6 | 0.17498923222756 | 0.0131007241261471 | 0.643255269145744 | 96.540633136031 | 24.954107839007 | 19.5275116257295 | 0.95419752608832 |
| HFrEFmeta | GCST90274783 | CXCL6 | Weighted_mode | 7 | 0.0549009112254461 | 0.114206072867849 | 0.63071695943237 | 1.05643592854742 | 0.845-1.321 | 8.97499489006482 | 6 | 0.17498923222756 | 0.0131007241261471 | 0.643255269145744 | 96.540633136031 | 24.954107839007 | 19.5275116257295 | 0.95419752608832 |
| HFrEFmeta | GCST90274817 | CXCL8 | Egger | 15 | 0.0294452622495456 | 0.0938421381734021 | 0.753692375642357 | 1.02988306044702 | 0.857-1.238 | 12.1108660433173 | 14 | 0.597399712802753 | -0.0003281569159422 | 0.968219661858991 | 95.8713648835197 | 25.1558662366469 | 19.6224093159788 | 0.909847050368547 |
| HFrEFmeta | GCST90274817 | CXCL8 | IVW_FE | 15 | 0.0260829709512258 | 0.0410403890595832 | 0.525073712367465 | 1.02642610849107 | 0.947-1.112 | 12.1108660433173 | 14 | 0.597399712802753 | -0.0003281569159422 | 0.968219661858991 | 95.8713648835197 | 25.1558662366469 | 19.6224093159788 | 0.909847050368547 |
| HFrEFmeta | GCST90274817 | CXCL8 | IVW_RE | 15 | 0.0260829709512258 | 0.0410403890595832 | 0.525073712367465 | 1.02642610849107 | 0.947-1.112 | 12.1108660433173 | 14 | 0.597399712802753 | -0.0003281569159422 | 0.968219661858991 | 95.8713648835197 | 25.1558662366469 | 19.6224093159788 | 0.909847050368547 |
| HFrEFmeta | GCST90274817 | CXCL8 | Simple_mode | 15 | 0.095812695760582 | 0.117223966888596 | 0.413729968924177 | 1.10055290646241 | 0.875-1.385 | 12.1108660433173 | 14 | 0.597399712802753 | -0.0003281569159422 | 0.968219661858991 | 95.8713648835197 | 25.1558662366469 | 19.6224093159788 | 0.909847050368547 |
| HFrEFmeta | GCST90274817 | CXCL8 | Weighted_median | 15 | 0.024291536942505 | 0.0591802026880662 | 0.681463199491501 | 1.02458897989152 | 0.912-1.151 | 12.1108660433173 | 14 | 0.597399712802753 | -0.0003281569159422 | 0.968219661858991 | 95.8713648835197 | 25.1558662366469 | 19.6224093159788 | 0.909847050368547 |
| HFrEFmeta | GCST90274817 | CXCL8 | Weighted_mode | 15 | -0.0954942464606877 | 0.104539263285865 | 0.360991554488576 | 0.908923591166241 | 0.741-1.116 | 12.1108660433173 | 14 | 0.597399712802753 | -0.0003281569159422 | 0.968219661858991 | 95.8713648835197 | 25.1558662366469 | 19.6224093159788 | 0.909847050368547 |
| HFrEFmeta | GCST90274784 | CXCL9 | Egger | 15 | -0.0140417431905146 | 0.102828407862494 | 0.891382471463325 | 0.986056382264328 | 0.806-1.206 | 16.8614288177808 | 14 | 0.263637612193805 | 0.000696607082798 | 0.929431879690403 | 95.5924466689927 | 21.9591768100578 | 19.5374461678513 | 0.98128991689426 |
| HFrEFmeta | GCST90274784 | CXCL9 | IVW_FE | 15 | -0.0060360442880248 | 0.0430443226021239 | 0.888479390462593 | 0.993982136029839 | 0.914-1.081 | 16.8614288177808 | 14 | 0.263637612193805 | 0.000696607082798 | 0.929431879690403 | 95.5924466689927 | 21.9591768100578 | 19.5374461678513 | 0.98128991689426 |
| HFrEFmeta | GCST90274784 | CXCL9 | IVW_RE | 15 | -0.0060360442880248 | 0.0472388206387042 | 0.898325292971942 | 0.993982136029839 | 0.906-1.090 | 16.8614288177808 | 14 | 0.263637612193805 | 0.000696607082798 | 0.929431879690403 | 95.5924466689927 | 21.9591768100578 | 19.5374461678513 | 0.98128991689426 |
| HFrEFmeta | GCST90274784 | CXCL9 | Simple_mode | 15 | 0.0231750178327125 | 0.106048661127515 | 0.827014688465136 | 1.02344564511213 | 0.831-1.260 | 16.8614288177808 | 14 | 0.263637612193805 | 0.000696607082798 | 0.929431879690403 | 95.5924466689927 | 21.9591768100578 | 19.5374461678513 | 0.98128991689426 |
| HFrEFmeta | GCST90274784 | CXCL9 | Weighted_median | 15 | 0.0217941083077656 | 0.0608865847040797 | 0.720383739310208 | 1.02203333463346 | 0.907-1.152 | 16.8614288177808 | 14 | 0.263637612193805 | 0.000696607082798 | 0.929431879690403 | 95.5924466689927 | 21.9591768100578 | 19.5374461678513 | 0.98128991689426 |
| HFrEFmeta | GCST90274784 | CXCL9 | Weighted_mode | 15 | 0.0303896275771393 | 0.0940700527313144 | 0.746654984496958 | 1.03085610568356 | 0.857-1.240 | 16.8614288177808 | 14 | 0.263637612193805 | 0.000696607082798 | 0.929431879690403 | 95.5924466689927 | 21.9591768100578 | 19.5374461678513 | 0.98128991689426 |
| HFrEFmeta | GCST90274785 | DNER | Egger | 9 | 0.272103642269256 | 0.603561038610677 | 0.652111815826487 | 1.31272304785648 | 0.402-4.285 | 20.7008372347135 | 8 | 0.0079860471983802 | -0.0185448015186959 | 0.624205759383392 | 95.600276433337 | 22.19767556694 | 20.25 | 0.98128991689426 |
| HFrEFmeta | GCST90274785 | DNER | IVW_FE | 9 | -0.0190383657332147 | 0.0623201827758089 | 0.759990869922494 | 0.981141719299263 | 0.868-1.109 | 20.7008372347135 | 8 | 0.0079860471983802 | -0.0185448015186959 | 0.624205759383392 | 95.600276433337 | 22.19767556694 | 20.25 | 0.98128991689426 |
| HFrEFmeta | GCST90274785 | DNER | IVW_RE | 9 | -0.0190383657332147 | 0.100248453172337 | 0.849378233613249 | 0.981141719299263 | 0.806-1.194 | 20.7008372347135 | 8 | 0.0079860471983802 | -0.0185448015186959 | 0.624205759383392 | 95.600276433337 | 22.19767556694 | 20.25 | 0.98128991689426 |
| HFrEFmeta | GCST90274785 | DNER | Simple_mode | 9 | -0.234085205227665 | 0.20562688989561 | 0.254954399809323 | 0.791294390604429 | 0.529-1.184 | 20.7008372347135 | 8 | 0.0079860471983802 | -0.0185448015186959 | 0.624205759383392 | 95.600276433337 | 22.19767556694 | 20.25 | 0.98128991689426 |
| HFrEFmeta | GCST90274785 | DNER | Weighted_median | 9 | -0.0577327390481207 | 0.0955599057711584 | 0.545742375507326 | 0.943902181924705 | 0.783-1.138 | 20.7008372347135 | 8 | 0.0079860471983802 | -0.0185448015186959 | 0.624205759383392 | 95.600276433337 | 22.19767556694 | 20.25 | 0.98128991689426 |
| HFrEFmeta | GCST90274785 | DNER | Weighted_mode | 9 | -0.241041576835241 | 0.161944719572751 | 0.136640462685162 | 0.785808954259726 | 0.572-1.079 | 20.7008372347135 | 8 | 0.0079860471983802 | -0.0185448015186959 | 0.624205759383392 | 95.600276433337 | 22.19767556694 | 20.25 | 0.98128991689426 |
| HFrEFmeta | GCST90274758 | EIF4EBP1 | Egger | 6 | 0.0244350149362223 | 0.176910224877039 | 0.890144799223637 | 1.02473599640931 | 0.724-1.449 | 5.13159321922116 | 5 | 0.400032536021454 | 0.0021771827078959 | 0.891690878232192 | 97.9660076545059 | 41.9194469442624 | 19.6600213599146 | 0.809480219636278 |
| HFrEFmeta | GCST90274758 | EIF4EBP1 | IVW_FE | 6 | 0.0472364697040731 | 0.0504965283104334 | 0.349561618842521 | 1.04836988748769 | 0.950-1.157 | 5.13159321922116 | 5 | 0.400032536021454 | 0.0021771827078959 | 0.891690878232192 | 97.9660076545059 | 41.9194469442624 | 19.6600213599146 | 0.809480219636278 |
| HFrEFmeta | GCST90274758 | EIF4EBP1 | IVW_RE | 6 | 0.0472364697040731 | 0.0511567128029262 | 0.355815481158803 | 1.04836988748769 | 0.948-1.159 | 5.13159321922116 | 5 | 0.400032536021454 | 0.0021771827078959 | 0.891690878232192 | 97.9660076545059 | 41.9194469442624 | 19.6600213599146 | 0.809480219636278 |
| HFrEFmeta | GCST90274758 | EIF4EBP1 | Simple_mode | 6 | 0.0670248847836837 | 0.0993713800191775 | 0.500000591619171 | 1.06932208769235 | 0.880-1.299 | 5.13159321922116 | 5 | 0.400032536021454 | 0.0021771827078959 | 0.891690878232192 | 97.9660076545059 | 41.9194469442624 | 19.6600213599146 | 0.809480219636278 |
| HFrEFmeta | GCST90274758 | EIF4EBP1 | Weighted_median | 6 | 0.0846388003125079 | 0.0628480955126342 | 0.178070361154823 | 1.08832389344544 | 0.962-1.231 | 5.13159321922116 | 5 | 0.400032536021454 | 0.0021771827078959 | 0.891690878232192 | 97.9660076545059 | 41.9194469442624 | 19.6600213599146 | 0.809480219636278 |
| HFrEFmeta | GCST90274758 | EIF4EBP1 | Weighted_mode | 6 | 0.0809402900941414 | 0.0676160450020425 | 0.231284164990529 | 1.08430615081561 | 0.950-1.238 | 5.13159321922116 | 5 | 0.400032536021454 | 0.0021771827078959 | 0.891690878232192 | 97.9660076545059 | 41.9194469442624 | 19.6600213599146 | 0.809480219636278 |
| HFrEFmeta | GCST90274787 | FGF19 | Egger | 8 | 0.0026303145566546 | 0.172386365425997 | 0.987826148904442 | 1.00263377686898 | 0.715-1.406 | 5.60029913468963 | 7 | 0.58711508102984 | 0.0046266458819771 | 0.771646713346637 | 96.5354000020082 | 30.7206809463769 | 19.8767361111111 | 0.809480219636278 |
| HFrEFmeta | GCST90274787 | FGF19 | IVW_FE | 8 | 0.0503595013851466 | 0.0516789355172774 | 0.329823908697176 | 1.05164909773327 | 0.950-1.164 | 5.60029913468963 | 7 | 0.58711508102984 | 0.0046266458819771 | 0.771646713346637 | 96.5354000020082 | 30.7206809463769 | 19.8767361111111 | 0.809480219636278 |
| HFrEFmeta | GCST90274787 | FGF19 | IVW_RE | 8 | 0.0503595013851466 | 0.0516789355172774 | 0.329823908697176 | 1.05164909773327 | 0.950-1.164 | 5.60029913468963 | 7 | 0.58711508102984 | 0.0046266458819771 | 0.771646713346637 | 96.5354000020082 | 30.7206809463769 | 19.8767361111111 | 0.809480219636278 |
| HFrEFmeta | GCST90274787 | FGF19 | Simple_mode | 8 | -0.0641495596037854 | 0.118408115479578 | 0.587979317762436 | 0.937864722364811 | 0.744-1.183 | 5.60029913468963 | 7 | 0.58711508102984 | 0.0046266458819771 | 0.771646713346637 | 96.5354000020082 | 30.7206809463769 | 19.8767361111111 | 0.809480219636278 |
| HFrEFmeta | GCST90274787 | FGF19 | Weighted_median | 8 | 0.0666792358945296 | 0.0702592871317116 | 0.342597647797834 | 1.06895254157088 | 0.931-1.227 | 5.60029913468963 | 7 | 0.58711508102984 | 0.0046266458819771 | 0.771646713346637 | 96.5354000020082 | 30.7206809463769 | 19.8767361111111 | 0.809480219636278 |
| HFrEFmeta | GCST90274787 | FGF19 | Weighted_mode | 8 | -0.0641495596037854 | 0.123525576062773 | 0.603536155561723 | 0.937864722364811 | 0.736-1.195 | 5.60029913468963 | 7 | 0.58711508102984 | 0.0046266458819771 | 0.771646713346637 | 96.5354000020082 | 30.7206809463769 | 19.8767361111111 | 0.809480219636278 |
| HFrEFmeta | GCST90274788 | FGF21 | Egger | 9 | -0.0146093464009261 | 0.116196145481349 | 0.899945619470524 | 0.985496852306631 | 0.785-1.238 | 1.61330243505753 | 8 | 0.99066277860031 | 0.0013581020121253 | 0.902513036271815 | 97.7792526835888 | 40.6148637231968 | 19.5613260663934 | 0.98128991689426 |
| HFrEFmeta | GCST90274788 | FGF21 | IVW_FE | 9 | -0.0014170999660447 | 0.0436076800679482 | 0.974076052460657 | 0.998583903645983 | 0.917-1.088 | 1.61330243505753 | 8 | 0.99066277860031 | 0.0013581020121253 | 0.902513036271815 | 97.7792526835888 | 40.6148637231968 | 19.5613260663934 | 0.98128991689426 |
| HFrEFmeta | GCST90274788 | FGF21 | IVW_RE | 9 | -0.0014170999660447 | 0.0436076800679482 | 0.974076052460657 | 0.998583903645983 | 0.917-1.088 | 1.61330243505753 | 8 | 0.99066277860031 | 0.0013581020121253 | 0.902513036271815 | 97.7792526835888 | 40.6148637231968 | 19.5613260663934 | 0.98128991689426 |
| HFrEFmeta | GCST90274788 | FGF21 | Simple_mode | 9 | 0.0517740009916638 | 0.0826210386026162 | 0.530892437914389 | 1.053137707539 | 0.896-1.238 | 1.61330243505753 | 8 | 0.99066277860031 | 0.0013581020121253 | 0.902513036271815 | 97.7792526835888 | 40.6148637231968 | 19.5613260663934 | 0.98128991689426 |
| HFrEFmeta | GCST90274788 | FGF21 | Weighted_median | 9 | -0.0055224300810226 | 0.0550984587825684 | 0.920163003704179 | 0.994492790504881 | 0.893-1.108 | 1.61330243505753 | 8 | 0.99066277860031 | 0.0013581020121253 | 0.902513036271815 | 97.7792526835888 | 40.6148637231968 | 19.5613260663934 | 0.98128991689426 |
| HFrEFmeta | GCST90274788 | FGF21 | Weighted_mode | 9 | -0.0538673626263315 | 0.0654446361118507 | 0.410452148488048 | 0.947557779742434 | 0.833-1.077 | 1.61330243505753 | 8 | 0.99066277860031 | 0.0013581020121253 | 0.902513036271815 | 97.7792526835888 | 40.6148637231968 | 19.5613260663934 | 0.98128991689426 |
| HFrEFmeta | GCST90274789 | FGF23 | Egger | 11 | -0.343130944633197 | 0.225004674168689 | 0.127260409573834 | 0.709545294328533 | 0.457-1.103 | 13.8593987831238 | 10 | 0.179502010951463 | 0.0211310926975791 | 0.206228730710089 | 96.5661695267837 | 26.6937069441501 | 19.6020421436004 | 0.809480219636278 |
| HFrEFmeta | GCST90274789 | FGF23 | IVW_FE | 11 | -0.0685834266502891 | 0.0513563832904128 | 0.18173201008886 | 0.933715560092598 | 0.844-1.033 | 13.8593987831238 | 10 | 0.179502010951463 | 0.0211310926975791 | 0.206228730710089 | 96.5661695267837 | 26.6937069441501 | 19.6020421436004 | 0.809480219636278 |
| HFrEFmeta | GCST90274789 | FGF23 | IVW_RE | 11 | -0.0685834266502891 | 0.0604597889794563 | 0.256641764483569 | 0.933715560092598 | 0.829-1.051 | 13.8593987831238 | 10 | 0.179502010951463 | 0.0211310926975791 | 0.206228730710089 | 96.5661695267837 | 26.6937069441501 | 19.6020421436004 | 0.809480219636278 |
| HFrEFmeta | GCST90274789 | FGF23 | Simple_mode | 11 | -0.157589129359693 | 0.0925400106818564 | 0.0885812317763694 | 0.854200675856187 | 0.713-1.024 | 13.8593987831238 | 10 | 0.179502010951463 | 0.0211310926975791 | 0.206228730710089 | 96.5661695267837 | 26.6937069441501 | 19.6020421436004 | 0.809480219636278 |
| HFrEFmeta | GCST90274789 | FGF23 | Weighted_median | 11 | -0.138441078006033 | 0.0696728048453022 | 0.0469204647338213 | 0.87071455399537 | 0.760-0.998 | 13.8593987831238 | 10 | 0.179502010951463 | 0.0211310926975791 | 0.206228730710089 | 96.5661695267837 | 26.6937069441501 | 19.6020421436004 | 0.809480219636278 |
| HFrEFmeta | GCST90274789 | FGF23 | Weighted_mode | 11 | -0.154940069406238 | 0.0827132919192732 | 0.0610382173749441 | 0.856466504491721 | 0.728-1.007 | 13.8593987831238 | 10 | 0.179502010951463 | 0.0211310926975791 | 0.206228730710089 | 96.5661695267837 | 26.6937069441501 | 19.6020421436004 | 0.809480219636278 |
| HFrEFmeta | GCST90274790 | FGF5 | Egger | 15 | 0.0575279591389271 | 0.0442820111835059 | 0.193900326879333 | 1.05921488497686 | 0.971-1.155 | 43.6632659934424 | 14 | 6.7065042338921E-05 | -0.0050283594737117 | 0.525039444697714 | 99.2989259480094 | 137.040837207838 | 19.5350504049881 | 0.809480219636278 |
| HFrEFmeta | GCST90274790 | FGF5 | IVW_FE | 15 | 0.0384113782665499 | 0.0180074154974533 | 0.0329176156708453 | 1.03915863223787 | 1.003-1.076 | 43.6632659934424 | 14 | 6.7065042338921E-05 | -0.0050283594737117 | 0.525039444697714 | 99.2989259480094 | 137.040837207838 | 19.5350504049881 | 0.809480219636278 |
| HFrEFmeta | GCST90274790 | FGF5 | IVW_RE | 15 | 0.0384113782665499 | 0.0318013441282204 | 0.227103455659924 | 1.03915863223787 | 0.976-1.106 | 43.6632659934424 | 14 | 6.7065042338921E-05 | -0.0050283594737117 | 0.525039444697714 | 99.2989259480094 | 137.040837207838 | 19.5350504049881 | 0.809480219636278 |
| HFrEFmeta | GCST90274790 | FGF5 | Simple_mode | 15 | -0.0575340635891623 | 0.0706107775824128 | 0.415183541478129 | 0.944089730753968 | 0.822-1.084 | 43.6632659934424 | 14 | 6.7065042338921E-05 | -0.0050283594737117 | 0.525039444697714 | 99.2989259480094 | 137.040837207838 | 19.5350504049881 | 0.809480219636278 |
| HFrEFmeta | GCST90274790 | FGF5 | Weighted_median | 15 | 0.0409642668093703 | 0.0198524849499146 | 0.0390715349123972 | 1.04181487751073 | 1.002-1.083 | 43.6632659934424 | 14 | 6.7065042338921E-05 | -0.0050283594737117 | 0.525039444697714 | 99.2989259480094 | 137.040837207838 | 19.5350504049881 | 0.809480219636278 |
| HFrEFmeta | GCST90274790 | FGF5 | Weighted_mode | 15 | 0.0412191912561009 | 0.0185369132854565 | 0.0261735127205805 | 1.04208049544679 | 1.005-1.081 | 43.6632659934424 | 14 | 6.7065042338921E-05 | -0.0050283594737117 | 0.525039444697714 | 99.2989259480094 | 137.040837207838 | 19.5350504049881 | 0.809480219636278 |
| HFrEFmeta | GCST90274791 | FLT3LG | Egger | 18 | 0.0279495915375823 | 0.154299648499513 | 0.856258943823997 | 1.02834384588278 | 0.760-1.391 | 34.0903662861906 | 17 | 0.0081734497324451 | 0.0022345410227196 | 0.86238234510878 | 96.5408675095764 | 27.3157234666124 | 19.7488295184304 | 0.809480219636278 |
| HFrEFmeta | GCST90274791 | FLT3LG | IVW_FE | 18 | 0.0531159314797407 | 0.0358309070702251 | 0.138232447969388 | 1.0545518937945 | 0.983-1.131 | 34.0903662861906 | 17 | 0.0081734497324451 | 0.0022345410227196 | 0.86238234510878 | 96.5408675095764 | 27.3157234666124 | 19.7488295184304 | 0.809480219636278 |
| HFrEFmeta | GCST90274791 | FLT3LG | IVW_RE | 18 | 0.0531159314797407 | 0.0507398496132861 | 0.295178584920419 | 1.0545518937945 | 0.955-1.165 | 34.0903662861906 | 17 | 0.0081734497324451 | 0.0022345410227196 | 0.86238234510878 | 96.5408675095764 | 27.3157234666124 | 19.7488295184304 | 0.809480219636278 |
| HFrEFmeta | GCST90274791 | FLT3LG | Simple_mode | 18 | -0.075465821655016 | 0.116323095693696 | 0.516493237346238 | 0.927311423962137 | 0.738-1.165 | 34.0903662861906 | 17 | 0.0081734497324451 | 0.0022345410227196 | 0.86238234510878 | 96.5408675095764 | 27.3157234666124 | 19.7488295184304 | 0.809480219636278 |
| HFrEFmeta | GCST90274791 | FLT3LG | Weighted_median | 18 | 0.008951874117726 | 0.0557244651553244 | 0.872372764155016 | 1.0089920619722 | 0.905-1.125 | 34.0903662861906 | 17 | 0.0081734497324451 | 0.0022345410227196 | 0.86238234510878 | 96.5408675095764 | 27.3157234666124 | 19.7488295184304 | 0.809480219636278 |
| HFrEFmeta | GCST90274791 | FLT3LG | Weighted_mode | 18 | -0.0410384023392571 | 0.0747389779362443 | 0.58294389921923 | 0.959792270971662 | 0.829-1.111 | 34.0903662861906 | 17 | 0.0081734497324451 | 0.0022345410227196 | 0.86238234510878 | 96.5408675095764 | 27.3157234666124 | 19.7488295184304 | 0.809480219636278 |
| HFrEFmeta | GCST90274792 | GDNF | Egger | 7 | -0.0734885993790943 | 0.178648718298417 | 0.68080996439199 | 0.929146738580869 | 0.655-1.319 | 6.02247876042911 | 6 | 0.42067671287155 | 0.0033132346363738 | 0.852076603985414 | 97.2442266416913 | 32.4818477897067 | 19.7480476884631 | 0.909847050368547 |
| HFrEFmeta | GCST90274792 | GDNF | IVW_FE | 7 | -0.0422103077095333 | 0.056205824097825 | 0.452655505994781 | 0.95866814406879 | 0.859-1.070 | 6.02247876042911 | 6 | 0.42067671287155 | 0.0033132346363738 | 0.852076603985414 | 97.2442266416913 | 32.4818477897067 | 19.7480476884631 | 0.909847050368547 |
| HFrEFmeta | GCST90274792 | GDNF | IVW_RE | 7 | -0.0422103077095333 | 0.0563110121071439 | 0.453500218833899 | 0.95866814406879 | 0.858-1.071 | 6.02247876042911 | 6 | 0.42067671287155 | 0.0033132346363738 | 0.852076603985414 | 97.2442266416913 | 32.4818477897067 | 19.7480476884631 | 0.909847050368547 |

| outcome | gcst | gene | method | n_iv | beta | se | p | OR | OR_95CI | Q | Q_df | Q_p | egger_intercept | egger_intercept_p | I2_GX | mean_F | min_F | FDR |
|---|---|---|---|---|---|---|---|---|---|---|---|---|---|---|---|---|---|---|
| HFrEFmeta | GCST90274792 | GDNF | Simple_mode | 7 | -0.0431928284601729 | 0.108163663827694 | 0.689651205188502 | 0.957726695296478 | 0.775-1.184 | 6.02247876042911 | 6 | 0.42067671287155 | 0.0033132346363738 | 0.852076603985414 | 97.2442266416913 | 32.4818477897067 | 19.7480476884631 | 0.909847050368547 |
| HFrEFmeta | GCST90274792 | GDNF | Weighted_median | 7 | -0.0652908837099238 | 0.0730245772168283 | 0.371271252259743 | 0.936794925357564 | 0.812-1.081 | 6.02247876042911 | 6 | 0.42067671287155 | 0.0033132346363738 | 0.852076603985414 | 97.2442266416913 | 32.4818477897067 | 19.7480476884631 | 0.909847050368547 |
| HFrEFmeta | GCST90274792 | GDNF | Weighted_mode | 7 | -0.0618568610079009 | 0.0847673530878012 | 0.465558265709253 | 0.940017430309177 | 0.796-1.110 | 6.02247876042911 | 6 | 0.42067671287155 | 0.0033132346363738 | 0.852076603985414 | 97.2442266416913 | 32.4818477897067 | 19.7480476884631 | 0.909847050368547 |
| HFrEFmeta | GCST90274793 | HGF | Egger | 11 | 0.235551869514552 | 0.228431860673535 | 0.3024615419612 | 1.26560702597677 | 0.809-1.980 | 25.8398730731322 | 10 | 0.0039616222273564 | -0.025940082637559 | 0.196404823035455 | 96.679099202072 | 27.4905310957257 | 19.8051024246777 | 0.909847050368547 |
| HFrEFmeta | GCST90274793 | HGF | IVW_FE | 11 | -0.0437194502445439 | 0.0474299616854699 | 0.356649279803538 | 0.957222468335366 | 0.872-1.050 | 25.8398730731322 | 10 | 0.0039616222273564 | -0.025940082637559 | 0.196404823035455 | 96.679099202072 | 27.4905310957257 | 19.8051024246777 | 0.909847050368547 |
| HFrEFmeta | GCST90274793 | HGF | IVW_RE | 11 | -0.0437194502445439 | 0.0762426463111648 | 0.566356871405175 | 0.957222468335366 | 0.824-1.112 | 25.8398730731322 | 10 | 0.0039616222273564 | -0.025940082637559 | 0.196404823035455 | 96.679099202072 | 27.4905310957257 | 19.8051024246777 | 0.909847050368547 |
| HFrEFmeta | GCST90274793 | HGF | Simple_mode | 11 | -0.044096599738395 | 0.113999469331346 | 0.69889385349567 | 0.956861520435868 | 0.765-1.196 | 25.8398730731322 | 10 | 0.0039616222273564 | -0.025940082637559 | 0.196404823035455 | 96.679099202072 | 27.4905310957257 | 19.8051024246777 | 0.909847050368547 |
| HFrEFmeta | GCST90274793 | HGF | Weighted_median | 11 | -0.0301381755341419 | 0.0700058687928721 | 0.666825224246791 | 0.970311450982233 | 0.846-1.113 | 25.8398730731322 | 10 | 0.0039616222273564 | -0.025940082637559 | 0.196404823035455 | 96.679099202072 | 27.4905310957257 | 19.8051024246777 | 0.909847050368547 |
| HFrEFmeta | GCST90274793 | HGF | Weighted_mode | 11 | 0.0029910889223999 | 0.0802291587250841 | 0.970260302264466 | 1.00299556669223 | 0.857-1.174 | 25.8398730731322 | 10 | 0.0039616222273564 | -0.025940082637559 | 0.196404823035455 | 96.679099202072 | 27.4905310957257 | 19.8051024246777 | 0.909847050368547 |
| HFrEFmeta | GCST90274794 | IFNG | Egger | 8 | -0.0245005362835795 | 0.0956108362917959 | 0.797755707210425 | 0.97579716561427 | 0.809-1.177 | 4.06157414569556 | 7 | 0.772658588873845 | -0.0002767910279905 | 0.975238125343349 | 95.9375172109148 | 21.5505516680608 | 19.5734063756028 | 0.909847050368547 |
| HFrEFmeta | GCST90274794 | IFNG | IVW_FE | 8 | -0.0270637525516279 | 0.0481878008277738 | 0.574367599187126 | 0.973299189239551 | 0.886-1.070 | 4.06157414569556 | 7 | 0.772658588873845 | -0.0002767910279905 | 0.975238125343349 | 95.9375172109148 | 21.5505516680608 | 19.5734063756028 | 0.909847050368547 |
| HFrEFmeta | GCST90274794 | IFNG | IVW_RE | 8 | -0.0270637525516279 | 0.0481878008277738 | 0.574367599187126 | 0.973299189239551 | 0.886-1.070 | 4.06157414569556 | 7 | 0.772658588873845 | -0.0002767910279905 | 0.975238125343349 | 95.9375172109148 | 21.5505516680608 | 19.5734063756028 | 0.909847050368547 |
| HFrEFmeta | GCST90274794 | IFNG | Simple_mode | 8 | -0.0577924240527562 | 0.0878721531040987 | 0.510738902343133 | 0.943845846799799 | 0.795-1.121 | 4.06157414569556 | 7 | 0.772658588873845 | -0.0002767910279905 | 0.975238125343349 | 95.9375172109148 | 21.5505516680608 | 19.5734063756028 | 0.909847050368547 |
| HFrEFmeta | GCST90274794 | IFNG | Weighted_median | 8 | -0.01952946816806 | 0.0630157443628803 | 0.756626274465465 | 0.980659996509286 | 0.867-1.110 | 4.06157414569556 | 7 | 0.772658588873845 | -0.0002767910279905 | 0.975238125343349 | 95.9375172109148 | 21.5505516680608 | 19.5734063756028 | 0.909847050368547 |
| HFrEFmeta | GCST90274794 | IFNG | Weighted_mode | 8 | -0.0161645203668449 | 0.0758605538172367 | 0.831262985266643 | 0.9839654243855 | 0.848-1.142 | 4.06157414569556 | 7 | 0.772658588873845 | -0.0002767910279905 | 0.975238125343349 | 95.9375172109148 | 21.5505516680608 | 19.5734063756028 | 0.909847050368547 |
| HFrEFmeta | GCST90274795 | IL10 | Egger | 11 | -0.183150807457496 | 0.359183991130838 | 0.610115884032424 | 0.832642577558141 | 0.412-1.683 | 15.5604355523869 | 10 | 0.112925884344734 | 0.0067149774345777 | 0.789074479798365 | 96.1153186489613 | 23.6862406557295 | 19.9132613852785 | 0.809480219636278 |
| HFrEFmeta | GCST90274795 | IL10 | IVW_FE | 11 | -0.0889058742991599 | 0.0534325899022576 | 0.0961347044832265 | 0.914931688107957 | 0.824-1.016 | 15.5604355523869 | 10 | 0.112925884344734 | 0.0067149774345777 | 0.789074479798365 | 96.1153186489613 | 23.6862406557295 | 19.9132613852785 | 0.809480219636278 |
| HFrEFmeta | GCST90274795 | IL10 | IVW_RE | 11 | -0.0889058742991599 | 0.0666526007045524 | 0.182246613478398 | 0.914931688107957 | 0.803-1.043 | 15.5604355523869 | 10 | 0.112925884344734 | 0.0067149774345777 | 0.789074479798365 | 96.1153186489613 | 23.6862406557295 | 19.9132613852785 | 0.809480219636278 |
| HFrEFmeta | GCST90274795 | IL10 | Simple_mode | 11 | 0.0297569324765488 | 0.123601745622785 | 0.809750061623472 | 1.03020409436002 | 0.809-1.313 | 15.5604355523869 | 10 | 0.112925884344734 | 0.0067149774345777 | 0.789074479798365 | 96.1153186489613 | 23.6862406557295 | 19.9132613852785 | 0.809480219636278 |
| HFrEFmeta | GCST90274795 | IL10 | Weighted_median | 11 | -0.0527133684117116 | 0.0731885866407527 | 0.47137706502652 | 0.948651887113644 | 0.822-1.095 | 15.5604355523869 | 10 | 0.112925884344734 | 0.0067149774345777 | 0.789074479798365 | 96.1153186489613 | 23.6862406557295 | 19.9132613852785 | 0.809480219636278 |
| HFrEFmeta | GCST90274795 | IL10 | Weighted_mode | 11 | 0.000513174868684 | 0.120173873987746 | 0.99659282798567 | 1.00051330656543 | 0.791-1.266 | 15.5604355523869 | 10 | 0.112925884344734 | 0.0067149774345777 | 0.789074479798365 | 96.1153186489613 | 23.6862406557295 | 19.9132613852785 | 0.809480219636278 |
| HFrEFmeta | GCST90274796 | IL10RA | Egger | 11 | -0.0204579801840112 | 0.103759888429203 | 0.843697198813874 | 0.979749864518597 | 0.799-1.201 | 13.380768371339 | 10 | 0.203154757862934 | 0.0054392512024906 | 0.568412268716187 | 95.6442762510565 | 20.8817233272793 | 19.5275116257295 | 0.909847050368547 |
| HFrEFmeta | GCST90274796 | IL10RA | IVW_FE | 11 | 0.0308371652858968 | 0.0432074524007832 | 0.475412613264253 | 1.03131755591365 | 0.948-1.122 | 13.380768371339 | 10 | 0.203154757862934 | 0.0054392512024906 | 0.568412268716187 | 95.6442762510565 | 20.8817233272793 | 19.5275116257295 | 0.909847050368547 |
| HFrEFmeta | GCST90274796 | IL10RA | IVW_RE | 11 | 0.0308371652858968 | 0.049980337750959 | 0.53724400465967 | 1.03131755591365 | 0.935-1.137 | 13.380768371339 | 10 | 0.203154757862934 | 0.0054392512024906 | 0.568412268716187 | 95.6442762510565 | 20.8817233272793 | 19.5275116257295 | 0.909847050368547 |
| HFrEFmeta | GCST90274796 | IL10RA | Simple_mode | 11 | 0.0099909116835559 | 0.115165628979287 | 0.930868207061509 | 1.01004098747034 | 0.806-1.266 | 13.380768371339 | 10 | 0.203154757862934 | 0.0054392512024906 | 0.568412268716187 | 95.6442762510565 | 20.8817233272793 | 19.5275116257295 | 0.909847050368547 |
| HFrEFmeta | GCST90274796 | IL10RA | Weighted_median | 11 | -0.0221389091853377 | 0.0632487211895257 | 0.726316666181485 | 0.978104357934603 | 0.864-1.107 | 13.380768371339 | 10 | 0.203154757862934 | 0.0054392512024906 | 0.568412268716187 | 95.6442762510565 | 20.8817233272793 | 19.5275116257295 | 0.909847050368547 |
| HFrEFmeta | GCST90274796 | IL10RA | Weighted_mode | 11 | -0.0137700449788035 | 0.0748494545408597 | 0.854037085879401 | 0.986324328418633 | 0.852-1.142 | 13.380768371339 | 10 | 0.203154757862934 | 0.0054392512024906 | 0.568412268716187 | 95.6442762510565 | 20.8817233272793 | 19.5275116257295 | 0.909847050368547 |
| HFrEFmeta | GCST90274797 | IL10RB | Egger | 11 | -0.0410820511677184 | 0.0342620437089471 | 0.230506828611482 | 0.959750378077762 | 0.897-1.026 | 14.0765836462224 | 10 | 0.169526966392419 | 0.0093642114300051 | 0.0964158275113456 | 99.3346317653561 | 152.96531754425 | 20.2833470507545 | 0.98128991689426 |
| HFrEFmeta | GCST90274797 | IL10RB | IVW_FE | 11 | -0.0012997949863085 | 0.0224161613990044 | 0.953760794599694 | 0.99870104938132 | 0.956-1.044 | 14.0765836462224 | 10 | 0.169526966392419 | 0.0093642114300051 | 0.0964158275113456 | 99.3346317653561 | 152.96531754425 | 20.2833470507545 | 0.98128991689426 |
| HFrEFmeta | GCST90274797 | IL10RB | IVW_RE | 11 | -0.0012997949863085 | 0.0265956052109509 | 0.961020866411477 | 0.99870104938132 | 0.948-1.052 | 14.0765836462224 | 10 | 0.169526966392419 | 0.0093642114300051 | 0.0964158275113456 | 99.3346317653561 | 152.96531754425 | 20.2833470507545 | 0.98128991689426 |
| HFrEFmeta | GCST90274797 | IL10RB | Simple_mode | 11 | 0.0849021993936294 | 0.0887416997278706 | 0.338701543511079 | 1.08861059471571 | 0.915-1.295 | 14.0765836462224 | 10 | 0.169526966392419 | 0.0093642114300051 | 0.0964158275113456 | 99.3346317653561 | 152.96531754425 | 20.2833470507545 | 0.98128991689426 |
| HFrEFmeta | GCST90274797 | IL10RB | Weighted_median | 11 | -0.0150584329668326 | 0.0243259804926706 | 0.535898728059312 | 0.985054378271525 | 0.939-1.033 | 14.0765836462224 | 10 | 0.169526966392419 | 0.0093642114300051 | 0.0964158275113456 | 99.3346317653561 | 152.96531754425 | 20.2833470507545 | 0.98128991689426 |
| HFrEFmeta | GCST90274797 | IL10RB | Weighted_mode | 11 | -0.0168589295907857 | 0.0230124995659362 | 0.463803162596365 | 0.98328238689998 | 0.940-1.029 | 14.0765836462224 | 10 | 0.169526966392419 | 0.0093642114300051 | 0.0964158275113456 | 99.3346317653561 | 152.96531754425 | 20.2833470507545 | 0.98128991689426 |
| HFrEFmeta | GCST90274798 | IL12B | Egger | 18 | -0.0229578514472025 | 0.0334686235931095 | 0.492743713739009 | 0.977303674840737 | 0.915-1.044 | 22.104184139511 | 17 | 0.180745500012504 | -0.0004815880967133 | 0.924032842549838 | 99.2164119095586 | 123.299190660618 | 19.7698298700884 | 0.809480219636278 |
| HFrEFmeta | GCST90274798 | IL12B | IVW_FE | 18 | -0.025269062641507 | 0.0196415269232331 | 0.198264388178036 | 0.975047527867585 | 0.938-1.013 | 22.104184139511 | 17 | 0.180745500012504 | -0.0004815880967133 | 0.924032842549838 | 99.2164119095586 | 123.299190660618 | 19.7698298700884 | 0.809480219636278 |
| HFrEFmeta | GCST90274798 | IL12B | IVW_RE | 18 | -0.025269062641507 | 0.0223969061843052 | 0.259219004843118 | 0.975047527867585 | 0.933-1.019 | 22.104184139511 | 17 | 0.180745500012504 | -0.0004815880967133 | 0.924032842549838 | 99.2164119095586 | 123.299190660618 | 19.7698298700884 | 0.809480219636278 |
| HFrEFmeta | GCST90274798 | IL12B | Simple_mode | 18 | -0.0194584043822159 | 0.0775294962090654 | 0.801829059266419 | 0.980729688397519 | 0.842-1.142 | 22.104184139511 | 17 | 0.180745500012504 | -0.0004815880967133 | 0.924032842549838 | 99.2164119095586 | 123.299190660618 | 19.7698298700884 | 0.809480219636278 |
| HFrEFmeta | GCST90274798 | IL12B | Weighted_median | 18 | -0.0183709792384167 | 0.022611693455501 | 0.416530703577754 | 0.981796738583406 | 0.939-1.026 | 22.104184139511 | 17 | 0.180745500012504 | -0.0004815880967133 | 0.924032842549838 | 99.2164119095586 | 123.299190660618 | 19.7698298700884 | 0.809480219636278 |
| HFrEFmeta | GCST90274798 | IL12B | Weighted_mode | 18 | -0.0194584043822159 | 0.0239764486370691 | 0.417042290560917 | 0.980729688397519 | 0.936-1.028 | 22.104184139511 | 17 | 0.180745500012504 | -0.0004815880967133 | 0.924032842549838 | 99.2164119095586 | 123.299190660618 | 19.7698298700884 | 0.809480219636278 |
| HFrEFmeta | GCST90274799 | IL13 | Egger | 14 | 0.043138881966895 | 0.104850812237094 | 0.680756474664706 | 1.04408288906707 | 0.850-1.282 | 5.32786746828369 | 13 | 0.967248692004091 | -0.0075802489029298 | 0.390537142499045 | 94.6716184850263 | 22.3082683523839 | 19.7158340255528 | 0.809480219636278 |
| HFrEFmeta | GCST90274799 | IL13 | IVW_FE | 14 | -0.0398325242239739 | 0.0406962563574153 | 0.327690607363236 | 0.960950361584171 | 0.887-1.041 | 5.32786746828369 | 13 | 0.967248692004091 | -0.0075802489029298 | 0.390537142499045 | 94.6716184850263 | 22.3082683523839 | 19.7158340255528 | 0.809480219636278 |
| HFrEFmeta | GCST90274799 | IL13 | IVW_RE | 14 | -0.0398325242239739 | 0.0406962563574153 | 0.327690607363236 | 0.960950361584171 | 0.887-1.041 | 5.32786746828369 | 13 | 0.967248692004091 | -0.0075802489029298 | 0.390537142499045 | 94.6716184850263 | 22.3082683523839 | 19.7158340255528 | 0.809480219636278 |
| HFrEFmeta | GCST90274799 | IL13 | Simple_mode | 14 | -0.0092124417128328 | 0.0908541835278704 | 0.919234443580953 | 0.990829862819307 | 0.829-1.184 | 5.32786746828369 | 13 | 0.967248692004091 | -0.0075802489029298 | 0.390537142499045 | 94.6716184850263 | 22.3082683523839 | 19.7158340255528 | 0.809480219636278 |
| HFrEFmeta | GCST90274799 | IL13 | Weighted_median | 14 | -0.0347878317213706 | 0.0527470716559145 | 0.509560896993313 | 0.965810308831653 | 0.871-1.071 | 5.32786746828369 | 13 | 0.967248692004091 | -0.0075802489029298 | 0.390537142499045 | 94.6716184850263 | 22.3082683523839 | 19.7158340255528 | 0.809480219636278 |
| HFrEFmeta | GCST90274799 | IL13 | Weighted_mode | 14 | -0.0065795100340881 | 0.0851574421690999 | 0.938414412610727 | 0.993442087548925 | 0.841-1.174 | 5.32786746828369 | 13 | 0.967248692004091 | -0.0075802489029298 | 0.390537142499045 | 94.6716184850263 | 22.3082683523839 | 19.7158340255528 | 0.809480219636278 |
| HFrEFmeta | GCST90274800 | IL15RA | Egger | 9 | 0.0270485351369247 | 0.0442233668126896 | 0.540779632466336 | 1.02741766741055 | 0.942-1.120 | 9.8519332666859 | 8 | 0.275572500401972 | -0.0002937515909855 | 0.971635849552411 | 98.5941052188994 | 113.300591464324 | 20.1390413046792 | 0.809480219636278 |
| HFrEFmeta | GCST90274800 | IL15RA | IVW_FE | 9 | 0.0258330218652913 | 0.0236502609122272 | 0.274704198242935 | 1.02616958628356 | 0.980-1.075 | 9.8519332666859 | 8 | 0.275572500401972 | -0.0002937515909855 | 0.971635849552411 | 98.5941052188994 | 113.300591464324 | 20.1390413046792 | 0.809480219636278 |
| HFrEFmeta | GCST90274800 | IL15RA | IVW_RE | 9 | 0.0258330218652913 | 0.0262453079839915 | 0.324972426709062 | 1.02616958628356 | 0.975-1.080 | 9.8519332666859 | 8 | 0.275572500401972 | -0.0002937515909855 | 0.971635849552411 | 98.5941052188994 | 113.300591464324 | 20.1390413046792 | 0.809480219636278 |
| HFrEFmeta | GCST90274800 | IL15RA | Simple_mode | 9 | 0.157063348857084 | 0.0938459035509666 | 0.0942032773711468 | 1.17006973413354 | 0.973-1.406 | 9.8519332666859 | 8 | 0.275572500401972 | -0.0002937515909855 | 0.971635849552411 | 98.5941052188994 | 113.300591464324 | 20.1390413046792 | 0.809480219636278 |
| HFrEFmeta | GCST90274800 | IL15RA | Weighted_median | 9 | 0.0273683992967173 | 0.0256085836617624 | 0.285195966448313 | 1.02774635406423 | 0.977-1.081 | 9.8519332666859 | 8 | 0.275572500401972 | -0.0002937515909855 | 0.971635849552411 | 98.5941052188994 | 113.300591464324 | 20.1390413046792 | 0.809480219636278 |
| HFrEFmeta | GCST90274800 | IL15RA | Weighted_mode | 9 | 0.0293578843621715 | 0.0269054414252826 | 0.275206689358047 | 1.02979307537237 | 0.977-1.086 | 9.8519332666859 | 8 | 0.275572500401972 | -0.0002937515909855 | 0.971635849552411 | 98.5941052188994 | 113.300591464324 | 20.1390413046792 | 0.809480219636278 |
| HFrEFmeta | GCST90274801 | IL17A | Egger | 9 | -0.173423509728198 | 0.169227479647987 | 0.305459829305075 | 0.840781460304763 | 0.603-1.171 | 10.3232804790998 | 8 | 0.24306492684958 | 0.0237793090171305 | 0.0962610961101138 | 95.3209207396522 | 22.4735485823832 | 19.8605860113422 | 0.809480219636278 |
| HFrEFmeta | GCST90274801 | IL17A | IVW_FE | 9 | 0.0924854531682487 | 0.0539690115934894 | 0.086588065691153 | 1.09689718506545 | 0.987-1.219 | 10.3232804790998 | 8 | 0.24306492684958 | 0.0237793090171305 | 0.0962610961101138 | 95.3209207396522 | 22.4735485823832 | 19.8605860113422 | 0.809480219636278 |
| HFrEFmeta | GCST90274801 | IL17A | IVW_RE | 9 | 0.0924854531682487 | 0.061306755717673 | 0.131409036315317 | 1.09689718506545 | 0.973-1.237 | 10.3232804790998 | 8 | 0.24306492684958 | 0.0237793090171305 | 0.0962610961101138 | 95.3209207396522 | 22.4735485823832 | 19.8605860113422 | 0.809480219636278 |
| HFrEFmeta | GCST90274801 | IL17A | Simple_mode | 9 | 0.0827666814852982 | 0.130306743283433 | 0.525318811351371 | 1.08628832779933 | 0.841-1.402 | 10.3232804790998 | 8 | 0.24306492684958 | 0.0237793090171305 | 0.0962610961101138 | 95.3209207396522 | 22.4735485823832 | 19.8605860113422 | 0.809480219636278 |
| HFrEFmeta | GCST90274801 | IL17A | Weighted_median | 9 | 0.0569884277635852 | 0.0763587464890448 | 0.455471221412279 | 1.05864355945107 | 0.911-1.230 | 10.3232804790998 | 8 | 0.24306492684958 | 0.0237793090171305 | 0.0962610961101138 | 95.3209207396522 | 22.4735485823832 | 19.8605860113422 | 0.809480219636278 |
| HFrEFmeta | GCST90274801 | IL17A | Weighted_mode | 9 | 0.0507393348626691 | 0.132049407133412 | 0.700796809845943 | 1.05204862513933 | 0.812-1.363 | 10.3232804790998 | 8 | 0.24306492684958 | 0.0237793090171305 | 0.0962610961101138 | 95.3209207396522 | 22.4735485823832 | 19.8605860113422 | 0.809480219636278 |
| HFrEFmeta | GCST90274802 | IL17C | Egger | 16 | 0.0704873558740444 | 0.124281149741071 | 0.570605159094455 | 1.0730310018058 | 0.841-1.369 | 10.0972538532199 | 15 | 0.813578173460534 | -0.0071862458111897 | 0.520552124159506 | 95.8058929988553 | 23.7400279582841 | 19.7291215006127 | 0.98128991689426 |
| HFrEFmeta | GCST90274802 | IL17C | IVW_FE | 16 | -0.0055702565709238 | 0.0378458558167029 | 0.882987787584145 | 0.994445228542849 | 0.923-1.071 | 10.0972538532199 | 15 | 0.813578173460534 | -0.0071862458111897 | 0.520552124159506 | 95.8058929988553 | 23.7400279582841 | 19.7291215006127 | 0.98128991689426 |
| HFrEFmeta | GCST90274802 | IL17C | IVW_RE | 16 | -0.0055702565709238 | 0.0378458558167029 | 0.882987787584145 | 0.994445228542849 | 0.923-1.071 | 10.0972538532199 | 15 | 0.813578173460534 | -0.0071862458111897 | 0.520552124159506 | 95.8058929988553 | 23.7400279582841 | 19.7291215006127 | 0.98128991689426 |
| HFrEFmeta | GCST90274802 | IL17C | Simple_mode | 16 | 0.0026276628718025 | 0.0910999597364751 | 0.97698922186348 | 1.00263111820371 | 0.839-1.199 | 10.0972538532199 | 15 | 0.813578173460534 | -0.0071862458111897 | 0.520552124159506 | 95.8058929988553 | 23.7400279582841 | 19.7291215006127 | 0.98128991689426 |
| HFrEFmeta | GCST90274802 | IL17C | Weighted_median | 16 | -0.0033699483011227 | 0.0515936636232388 | 0.947921530442737 | 0.996635723601525 | 0.901-1.103 | 10.0972538532199 | 15 | 0.813578173460534 | -0.0071862458111897 | 0.520552124159506 | 95.8058929988553 | 23.7400279582841 | 19.7291215006127 | 0.98128991689426 |
| HFrEFmeta | GCST90274802 | IL17C | Weighted_mode | 16 | -0.0010117214824639 | 0.0834530982061902 | 0.990327295273279 | 0.998988790135162 | 0.848-1.177 | 10.0972538532199 | 15 | 0.813578173460534 | -0.0071862458111897 | 0.520552124159506 | 95.8058929988553 | 23.7400279582841 | 19.7291215006127 | 0.98128991689426 |
| HFrEFmeta | GCST90274803 | IL18 | Egger | 9 | -0.0571535354497955 | 0.218731521916074 | 0.793864731501055 | 0.944449051824161 | 0.615-1.450 | 10.2449506498607 | 8 | 0.248252821380848 | -0.001651019026188 | 0.921623881578199 | 95.8242614273497 | 23.4320294620091 | 19.69140625 | 0.809480219636278 |
| HFrEFmeta | GCST90274803 | IL18 | IVW_FE | 9 | -0.0776061922285129 | 0.0562885628023834 | 0.167980964056021 | 0.925328756456328 | 0.829-1.033 | 10.2449506498607 | 8 | 0.248252821380848 | -0.001651019026188 | 0.921623881578199 | 95.8242614273497 | 23.4320294620091 | 19.69140625 | 0.809480219636278 |
| HFrEFmeta | GCST90274803 | IL18 | IVW_RE | 9 | -0.0776061922285129 | 0.0636986314870277 | 0.223097171665287 | 0.925328756456328 | 0.817-1.048 | 10.2449506498607 | 8 | 0.248252821380848 | -0.001651019026188 | 0.921623881578199 | 95.8242614273497 | 23.4320294620091 | 19.69140625 | 0.809480219636278 |
| HFrEFmeta | GCST90274803 | IL18 | Simple_mode | 9 | -0.21180556750372 | 0.131033361927058 | 0.106002513770645 | 0.80912200188409 | 0.626-1.046 | 10.2449506498607 | 8 | 0.248252821380848 | -0.001651019026188 | 0.921623881578199 | 95.8242614273497 | 23.4320294620091 | 19.69140625 | 0.809480219636278 |
| HFrEFmeta | GCST90274803 | IL18 | Weighted_median | 9 | -0.0967832517792078 | 0.0794628555340674 | 0.223235958556395 | 0.907752738602808 | 0.777-1.061 | 10.2449506498607 | 8 | 0.248252821380848 | -0.001651019026188 | 0.921623881578199 | 95.8242614273497 | 23.4320294620091 | 19.69140625 | 0.809480219636278 |
| HFrEFmeta | GCST90274803 | IL18 | Weighted_mode | 9 | -0.169886366965023 | 0.128433900173385 | 0.185917427711873 | 0.8437606902371 | 0.656-1.085 | 10.2449506498607 | 8 | 0.248252821380848 | -0.001651019026188 | 0.921623881578199 | 95.8242614273497 | 23.4320294620091 | 19.69140625 | 0.809480219636278 |
| HFrEFmeta | GCST90274804 | IL18R1 | Egger | 14 | 0.0124536784135309 | 0.0239851753462586 | 0.603604552420421 | 1.01253154838666 | 0.966-1.061 | 8.33406793337771 | 13 | 0.82117593323683 | -3.93763186250713E-05 | 0.994232369101676 | 99.4878128712087 | 181.774031458346 | 19.7258501783591 | 0.909847050368547 |
| HFrEFmeta | GCST90274804 | IL18R1 | IVW_FE | 14 | 0.0123331693824677 | 0.0172444350140377 | 0.474487279766326 | 1.01240953654275 | 0.979-1.047 | 8.33406793337771 | 13 | 0.82117593323683 | -3.93763186250713E-05 | 0.994232369101676 | 99.4878128712087 | 181.774031458346 | 19.7258501783591 | 0.909847050368547 |
| HFrEFmeta | GCST90274804 | IL18R1 | IVW_RE | 14 | 0.0123331693824677 | 0.0172444350140377 | 0.474487279766326 | 1.01240953654275 | 0.979-1.047 | 8.33406793337771 | 13 | 0.82117593323683 | -3.93763186250713E-05 | 0.994232369101676 | 99.4878128712087 | 181.774031458346 | 19.7258501783591 | 0.909847050368547 |
| HFrEFmeta | GCST90274804 | IL18R1 | Simple_mode | 14 | 0.0330537841168571 | 0.051429284140538 | 0.520416469183782 | 1.0336061293392 | 0.934-1.143 | 8.33406793337771 | 13 | 0.82117593323683 | -3.93763186250713E-05 | 0.994232369101676 | 99.4878128712087 | 181.774031458346 | 19.7258501783591 | 0.909847050368547 |
| HFrEFmeta | GCST90274804 | IL18R1 | Weighted_median | 14 | 0.0130725645208029 | 0.0204506142531291 | 0.522675914830947 | 1.01315838404506 | 0.973-1.055 | 8.33406793337771 | 13 | 0.82117593323683 | -3.93763186250713E-05 | 0.994232369101676 | 99.4878128712087 | 181.774031458346 | 19.7258501783591 | 0.909847050368547 |
| HFrEFmeta | GCST90274804 | IL18R1 | Weighted_mode | 14 | 0.0159866060502304 | 0.0188444198428387 | 0.396244779050137 | 1.01611507552067 | 0.979-1.054 | 8.33406793337771 | 13 | 0.82117593323683 | -3.93763186250713E-05 | 0.994232369101676 | 99.4878128712087 | 181.774031458346 | 19.7258501783591 | 0.909847050368547 |
| HFrEFmeta | GCST90274805 | IL1A | Egger | 13 | -0.0719990721268283 | 0.0664258593735288 | 0.278408584543176 | 0.93053175922626 | 0.817-1.060 | 4.35449242323951 | 12 | 0.976157401269866 | 0.0059367139776894 | 0.451458126841064 | 96.9783147311417 | 32.1739368709855 | 19.6122448979592 | 0.835495115437874 |
| HFrEFmeta | GCST90274805 | IL1A | IVW_FE | 13 | -0.0290185176159813 | 0.0339743145236848 | 0.393032370423603 | 0.971398476316107 | 0.909-1.038 | 4.35449242323951 | 12 | 0.976157401269866 | 0.0059367139776894 | 0.451458126841064 | 96.9783147311417 | 32.1739368709855 | 19.6122448979592 | 0.835495115437874 |
| HFrEFmeta | GCST90274805 | IL1A | IVW_RE | 13 | -0.0290185176159813 | 0.0339743145236848 | 0.393032370423603 | 0.971398476316107 | 0.909-1.038 | 4.35449242323951 | 12 | 0.976157401269866 | 0.0059367139776894 | 0.451458126841064 | 96.9783147311417 | 32.1739368709855 | 19.6122448979592 | 0.835495115437874 |
| HFrEFmeta | GCST90274805 | IL1A | Simple_mode | 13 | -0.009020185275308 | 0.073556637274522 | 0.902400798610789 | 0.991020374551893 | 0.858-1.145 | 4.35449242323951 | 12 | 0.976157401269866 | 0.0059367139776894 | 0.451458126841064 | 96.9783147311417 | 32.1739368709855 | 19.6122448979592 | 0.835495115437874 |

| outcome | gcst | gene | method | n_iv | beta | se | p | OR | OR_95CI | Q | Q_df | Q_p | egger_intercept | egger_intercept_p | I2_GX | mean_F | min_F | FDR |
|---|---|---|---|---|---|---|---|---|---|---|---|---|---|---|---|---|---|---|
| HFrEFmeta | GCST90274805 | IL1A | Weighted_median | 13 | -0.044375062587874 | 0.0455737670219315 | 0.330206763628362 | 0.956595107145153 | 0.875-1.046 | 4.35449242323951 | 12 | 0.976157401269866 | 0.0059367139776894 | 0.451458126841064 | 96.9783147311417 | 32.1739368709855 | 19.6122448979592 | 0.835495115437874 |
| HFrEFmeta | GCST90274805 | IL1A | Weighted_mode | 13 | -0.0487729650387374 | 0.0535979522273007 | 0.36283403673432 | 0.952397332646286 | 0.857-1.058 | 4.35449242323951 | 12 | 0.976157401269866 | 0.0059367139776894 | 0.451458126841064 | 96.9783147311417 | 32.1739368709855 | 19.6122448979592 | 0.835495115437874 |
| HFrEFmeta | GCST90274806 | IL2 | Egger | 9 | -0.0618052252913423 | 0.20580637600187 | 0.76394251276569 | 0.94006597003595 | 0.628-1.407 | 10.2320416072356 | 8 | 0.249115939373578 | 0.0082962988538137 | 0.670946350414756 | 93.9287503663832 | 22.047323088007 | 19.7470828983472 | 0.95419752608832 |
| HFrEFmeta | GCST90274806 | IL2 | IVW_FE | 9 | 0.0213071439085674 | 0.0535485237255493 | 0.690701335157318 | 1.02153576194462 | 0.920-1.135 | 10.2320416072356 | 8 | 0.249115939373578 | 0.0082962988538137 | 0.670946350414756 | 93.9287503663832 | 22.047323088007 | 19.7470828983472 | 0.95419752608832 |
| HFrEFmeta | GCST90274806 | IL2 | IVW_RE | 9 | 0.0213071439085674 | 0.0605596919756765 | 0.724960464365546 | 1.02153576194462 | 0.907-1.150 | 10.2320416072356 | 8 | 0.249115939373578 | 0.0082962988538137 | 0.670946350414756 | 93.9287503663832 | 22.047323088007 | 19.7470828983472 | 0.95419752608832 |
| HFrEFmeta | GCST90274806 | IL2 | Simple_mode | 9 | 0.133163931359084 | 0.124387343134278 | 0.284367977866142 | 1.1424372642745 | 0.895-1.458 | 10.2320416072356 | 8 | 0.249115939373578 | 0.0082962988538137 | 0.670946350414756 | 93.9287503663832 | 22.047323088007 | 19.7470828983472 | 0.95419752608832 |
| HFrEFmeta | GCST90274806 | IL2 | Weighted_median | 9 | 0.072429987524751 | 0.0743618377355229 | 0.33004613928447 | 1.07511753181553 | 0.929-1.244 | 10.2320416072356 | 8 | 0.249115939373578 | 0.0082962988538137 | 0.670946350414756 | 93.9287503663832 | 22.047323088007 | 19.7470828983472 | 0.95419752608832 |
| HFrEFmeta | GCST90274806 | IL2 | Weighted_mode | 9 | 0.124377492305135 | 0.127346654970267 | 0.328725416685536 | 1.1324432789463 | 0.882-1.454 | 10.2320416072356 | 8 | 0.249115939373578 | 0.0082962988538137 | 0.670946350414756 | 93.9287503663832 | 22.047323088007 | 19.7470828983472 | 0.95419752608832 |
| HFrEFmeta | GCST90274807 | IL20 | Egger | 5 | -0.0135654500675846 | 0.180564869308827 | 0.940112990878189 | 0.98652614600176 | 0.692-1.405 | 2.09542664580361 | 4 | 0.718212635127793 | -0.0053871405180575 | 0.748133991760186 | 93.6622230595252 | 20.6503073892775 | 20.105098855359 | 0.809480219636278 |
| HFrEFmeta | GCST90274807 | IL20 | IVW_FE | 5 | -0.0671245769745477 | 0.0691515749176893 | 0.331703863650325 | 0.935078704804526 | 0.817-1.071 | 2.09542664580361 | 4 | 0.718212635127793 | -0.0053871405180575 | 0.748133991760186 | 93.6622230595252 | 20.6503073892775 | 20.105098855359 | 0.809480219636278 |
| HFrEFmeta | GCST90274807 | IL20 | IVW_RE | 5 | -0.0671245769745477 | 0.0691515749176893 | 0.331703863650325 | 0.935078704804526 | 0.817-1.071 | 2.09542664580361 | 4 | 0.718212635127793 | -0.0053871405180575 | 0.748133991760186 | 93.6622230595252 | 20.6503073892775 | 20.105098855359 | 0.809480219636278 |
| HFrEFmeta | GCST90274807 | IL20 | Simple_mode | 5 | 0.0173009179594847 | 0.115719547839311 | 0.881153344053522 | 1.01745144567683 | 0.811-1.276 | 2.09542664580361 | 4 | 0.718212635127793 | -0.0053871405180575 | 0.748133991760186 | 93.6622230595252 | 20.6503073892775 | 20.105098855359 | 0.809480219636278 |
| HFrEFmeta | GCST90274807 | IL20 | Weighted_median | 5 | -0.0496141624910086 | 0.0859499892604972 | 0.563774269013348 | 0.95159651530649 | 0.804-1.126 | 2.09542664580361 | 4 | 0.718212635127793 | -0.0053871405180575 | 0.748133991760186 | 93.6622230595252 | 20.6503073892775 | 20.105098855359 | 0.809480219636278 |
| HFrEFmeta | GCST90274807 | IL20 | Weighted_mode | 5 | 0.0033559907411684 | 0.110924716505548 | 0.9758639477586 | 1.00336162838296 | 0.807-1.247 | 2.09542664580361 | 4 | 0.718212635127793 | -0.0053871405180575 | 0.748133991760186 | 93.6622230595252 | 20.6503073892775 | 20.105098855359 | 0.809480219636278 |
| HFrEFmeta | GCST90274808 | IL20RA | Egger | 6 | -0.240958771576043 | 0.384048293043143 | 0.530385340610479 | 0.785874026067971 | 0.370-1.668 | 11.2430472688134 | 5 | 0.0467684289658331 | 0.011051065094114 | 0.75663310532558 | 96.2722808495877 | 23.0062336551511 | 19.7858852292488 | 0.809480219636278 |
| HFrEFmeta | GCST90274808 | IL20RA | IVW_FE | 6 | -0.126337358697926 | 0.0624265247604746 | 0.0429931121425445 | 0.881317476509678 | 0.780-0.996 | 11.2430472688134 | 5 | 0.0467684289658331 | 0.011051065094114 | 0.75663310532558 | 96.2722808495877 | 23.0062336551511 | 19.7858852292488 | 0.809480219636278 |
| HFrEFmeta | GCST90274808 | IL20RA | IVW_RE | 6 | -0.126337358697926 | 0.0936108470122509 | 0.177143777104868 | 0.881317476509678 | 0.734-1.059 | 11.2430472688134 | 5 | 0.0467684289658331 | 0.011051065094114 | 0.75663310532558 | 96.2722808495877 | 23.0062336551511 | 19.7858852292488 | 0.809480219636278 |
| HFrEFmeta | GCST90274808 | IL20RA | Simple_mode | 6 | -0.029247347122955 | 0.136066593514473 | 0.829807259304537 | 0.971176217112399 | 0.744-1.268 | 11.2430472688134 | 5 | 0.0467684289658331 | 0.011051065094114 | 0.75663310532558 | 96.2722808495877 | 23.0062336551511 | 19.7858852292488 | 0.809480219636278 |
| HFrEFmeta | GCST90274808 | IL20RA | Weighted_median | 6 | -0.0810486377863359 | 0.0922612521024258 | 0.379689324734488 | 0.922148839075652 | 0.770-1.105 | 11.2430472688134 | 5 | 0.0467684289658331 | 0.011051065094114 | 0.75663310532558 | 96.2722808495877 | 23.0062336551511 | 19.7858852292488 | 0.809480219636278 |
| HFrEFmeta | GCST90274808 | IL20RA | Weighted_mode | 6 | -0.0077755801020878 | 0.115118153051821 | 0.94614836139407 | 0.992254571521475 | 0.792-1.243 | 11.2430472688134 | 5 | 0.0467684289658331 | 0.011051065094114 | 0.75663310532558 | 96.2722808495877 | 23.0062336551511 | 19.7858852292488 | 0.809480219636278 |
| HFrEFmeta | GCST90274809 | IL22RA1 | Egger | 9 | 0.0694252877737234 | 0.0989106418423437 | 0.482742107362369 | 1.07189197477733 | 0.883-1.301 | 3.23217819753234 | 8 | 0.91895341418132 | -0.002581834233271 | 0.800094589910522 | 95.6358003519124 | 21.3950289761688 | 19.9019935903478 | 0.809480219636278 |
| HFrEFmeta | GCST90274809 | IL22RA1 | IVW_FE | 9 | 0.0471364810888786 | 0.0451200151056337 | 0.296165730068469 | 1.04826506767491 | 0.960-1.145 | 3.23217819753234 | 8 | 0.91895341418132 | -0.002581834233271 | 0.800094589910522 | 95.6358003519124 | 21.3950289761688 | 19.9019935903478 | 0.809480219636278 |
| HFrEFmeta | GCST90274809 | IL22RA1 | IVW_RE | 9 | 0.0471364810888786 | 0.0451200151056337 | 0.296165730068469 | 1.04826506767491 | 0.960-1.145 | 3.23217819753234 | 8 | 0.91895341418132 | -0.002581834233271 | 0.800094589910522 | 95.6358003519124 | 21.3950289761688 | 19.9019935903478 | 0.809480219636278 |
| HFrEFmeta | GCST90274809 | IL22RA1 | Simple_mode | 9 | 0.050570312975148 | 0.0838651611730263 | 0.546511697258771 | 1.05187082092178 | 0.892-1.240 | 3.23217819753234 | 8 | 0.91895341418132 | -0.002581834233271 | 0.800094589910522 | 95.6358003519124 | 21.3950289761688 | 19.9019935903478 | 0.809480219636278 |
| HFrEFmeta | GCST90274809 | IL22RA1 | Weighted_median | 9 | 0.0378458696571064 | 0.0579077783436832 | 0.51339908288932 | 1.0385711452149 | 0.927-1.163 | 3.23217819753234 | 8 | 0.91895341418132 | -0.002581834233271 | 0.800094589910522 | 95.6358003519124 | 21.3950289761688 | 19.9019935903478 | 0.809480219636278 |
| HFrEFmeta | GCST90274809 | IL22RA1 | Weighted_mode | 9 | 0.044526749606874 | 0.0725256482942851 | 0.539251759234733 | 1.04553294393162 | 0.907-1.205 | 3.23217819753234 | 8 | 0.91895341418132 | -0.002581834233271 | 0.800094589910522 | 95.6358003519124 | 21.3950289761688 | 19.9019935903478 | 0.809480219636278 |
| HFrEFmeta | GCST90274810 | IL24 | Egger | 7 | -0.347224040383737 | 0.284246167235913 | 0.221873673745168 | 0.706646993058181 | 0.405-1.234 | 1.87746815285994 | 6 | 0.930615694562984 | 0.0293069990024972 | 0.20856503276012 | 96.0413030557733 | 21.7805551000204 | 19.8286851211073 | 0.98128991689426 |
| HFrEFmeta | GCST90274810 | IL24 | IVW_FE | 7 | 0.0019545537807361 | 0.0607786791631216 | 0.974345616783237 | 1.00195646516608 | 0.889-1.129 | 1.87746815285994 | 6 | 0.930615694562984 | 0.0293069990024972 | 0.20856503276012 | 96.0413030557733 | 21.7805551000204 | 19.8286851211073 | 0.98128991689426 |
| HFrEFmeta | GCST90274810 | IL24 | IVW_RE | 7 | 0.0019545537807361 | 0.0607786791631216 | 0.974345616783237 | 1.00195646516608 | 0.889-1.129 | 1.87746815285994 | 6 | 0.930615694562984 | 0.0293069990024972 | 0.20856503276012 | 96.0413030557733 | 21.7805551000204 | 19.8286851211073 | 0.98128991689426 |
| HFrEFmeta | GCST90274810 | IL24 | Simple_mode | 7 | 0.0701459825411228 | 0.113697526922413 | 0.537266004161273 | 1.07266476015251 | 0.858-1.340 | 1.87746815285994 | 6 | 0.930615694562984 | 0.0293069990024972 | 0.20856503276012 | 96.0413030557733 | 21.7805551000204 | 19.8286851211073 | 0.98128991689426 |
| HFrEFmeta | GCST90274810 | IL24 | Weighted_median | 7 | 0.0181002430482939 | 0.0772529165863552 | 0.814753244602846 | 1.01826504526597 | 0.875-1.185 | 1.87746815285994 | 6 | 0.930615694562984 | 0.0293069990024972 | 0.20856503276012 | 96.0413030557733 | 21.7805551000204 | 19.8286851211073 | 0.98128991689426 |
| HFrEFmeta | GCST90274810 | IL24 | Weighted_mode | 7 | 0.069084447398598 | 0.114568367432608 | 0.546510304383318 | 1.07152669296948 | 0.856-1.341 | 1.87746815285994 | 6 | 0.930615694562984 | 0.0293069990024972 | 0.20856503276012 | 96.0413030557733 | 21.7805551000204 | 19.8286851211073 | 0.98128991689426 |
| HFrEFmeta | GCST90274811 | IL2RB | Egger | 5 | 0.0417722945632015 | 0.323739550835548 | 0.897333469948164 | 1.04265703304281 | 0.553-1.967 | 1.63911074920496 | 4 | 0.801746181578592 | -0.0029121969801306 | 0.898938865673805 | 96.2979639017058 | 21.7568268556597 | 19.8185876034257 | 0.98128991689426 |
| HFrEFmeta | GCST90274811 | IL2RB | IVW_FE | 5 | 0.0016971362680239 | 0.0723671137228652 | 0.98128991689426 | 1.00169857721883 | 0.869-1.154 | 1.63911074920496 | 4 | 0.801746181578592 | -0.0029121969801306 | 0.898938865673805 | 96.2979639017058 | 21.7568268556597 | 19.8185876034257 | 0.98128991689426 |
| HFrEFmeta | GCST90274811 | IL2RB | IVW_RE | 5 | 0.0016971362680239 | 0.0723671137228652 | 0.98128991689426 | 1.00169857721883 | 0.869-1.154 | 1.63911074920496 | 4 | 0.801746181578592 | -0.0029121969801306 | 0.898938865673805 | 96.2979639017058 | 21.7568268556597 | 19.8185876034257 | 0.98128991689426 |
| HFrEFmeta | GCST90274811 | IL2RB | Simple_mode | 5 | 0.0266078132445092 | 0.119988019417043 | 0.824505455513677 | 1.02696496171785 | 0.812-1.299 | 1.63911074920496 | 4 | 0.801746181578592 | -0.0029121969801306 | 0.898938865673805 | 96.2979639017058 | 21.7568268556597 | 19.8185876034257 | 0.98128991689426 |
| HFrEFmeta | GCST90274811 | IL2RB | Weighted_median | 5 | 0.0155995157258281 | 0.0905710331074692 | 0.863252662876344 | 1.01572182332343 | 0.851-1.213 | 1.63911074920496 | 4 | 0.801746181578592 | -0.0029121969801306 | 0.898938865673805 | 96.2979639017058 | 21.7568268556597 | 19.8185876034257 | 0.98128991689426 |
| HFrEFmeta | GCST90274811 | IL2RB | Weighted_mode | 5 | 0.0185649634324208 | 0.116486902404548 | 0.873374358356491 | 1.01873836376081 | 0.811-1.280 | 1.63911074920496 | 4 | 0.801746181578592 | -0.0029121969801306 | 0.898938865673805 | 96.2979639017058 | 21.7568268556597 | 19.8185876034257 | 0.98128991689426 |
| HFrEFmeta | GCST90274812 | IL33 | Egger | 10 | -0.0059977907397159 | 0.0816605794356101 | 0.941449773259789 | 0.994020160100771 | 0.847-1.167 | 9.13670758992539 | 9 | 0.424751863497739 | 0.0068436522611996 | 0.464195150870244 | 95.5959442409342 | 20.9104785183906 | 19.5175861348492 | 0.809480219636278 |
| HFrEFmeta | GCST90274812 | IL33 | IVW_FE | 10 | 0.0453985750300032 | 0.040293975475241 | 0.259876135151275 | 1.04644486359247 | 0.967-1.132 | 9.13670758992539 | 9 | 0.424751863497739 | 0.0068436522611996 | 0.464195150870244 | 95.5959442409342 | 20.9104785183906 | 19.5175861348492 | 0.809480219636278 |
| HFrEFmeta | GCST90274812 | IL33 | IVW_RE | 10 | 0.0453985750300032 | 0.0405988494487465 | 0.263471681422036 | 1.04644486359247 | 0.966-1.133 | 9.13670758992539 | 9 | 0.424751863497739 | 0.0068436522611996 | 0.464195150870244 | 95.5959442409342 | 20.9104785183906 | 19.5175861348492 | 0.809480219636278 |
| HFrEFmeta | GCST90274812 | IL33 | Simple_mode | 10 | 0.0577744550849901 | 0.0822358491401562 | 0.48233881447507 | 1.05947600933374 | 0.902-1.245 | 9.13670758992539 | 9 | 0.424751863497739 | 0.0068436522611996 | 0.464195150870244 | 95.5959442409342 | 20.9104785183906 | 19.5175861348492 | 0.809480219636278 |
| HFrEFmeta | GCST90274812 | IL33 | Weighted_median | 10 | 0.0385466525969215 | 0.0576303639174906 | 0.503584706540219 | 1.03929921323428 | 0.928-1.164 | 9.13670758992539 | 9 | 0.424751863497739 | 0.0068436522611996 | 0.464195150870244 | 95.5959442409342 | 20.9104785183906 | 19.5175861348492 | 0.809480219636278 |
| HFrEFmeta | GCST90274812 | IL33 | Weighted_mode | 10 | 0.0409577832022213 | 0.0637741184168995 | 0.520722522092478 | 1.04180812281424 | 0.919-1.181 | 9.13670758992539 | 9 | 0.424751863497739 | 0.0068436522611996 | 0.464195150870244 | 95.5959442409342 | 20.9104785183906 | 19.5175861348492 | 0.809480219636278 |
| HFrEFmeta | GCST90274813 | IL4 | Egger | 9 | -0.0812200746267474 | 0.12741751493505 | 0.523843115692177 | 0.921990762342767 | 0.718-1.184 | 2.47993698857671 | 8 | 0.962659947923972 | 0.0091764051459878 | 0.423108863885495 | 95.8578790229459 | 21.5391862366495 | 19.5722240025637 | 0.965473577450087 |
| HFrEFmeta | GCST90274813 | IL4 | IVW_FE | 9 | 0.0124250954705176 | 0.0506807854108356 | 0.806329581167106 | 1.01250260766872 | 0.917-1.118 | 2.47993698857671 | 8 | 0.962659947923972 | 0.0091764051459878 | 0.423108863885495 | 95.8578790229459 | 21.5391862366495 | 19.5722240025637 | 0.965473577450087 |
| HFrEFmeta | GCST90274813 | IL4 | IVW_RE | 9 | 0.0124250954705176 | 0.0506807854108356 | 0.806329581167106 | 1.01250260766872 | 0.917-1.118 | 2.47993698857671 | 8 | 0.962659947923972 | 0.0091764051459878 | 0.423108863885495 | 95.8578790229459 | 21.5391862366495 | 19.5722240025637 | 0.965473577450087 |
| HFrEFmeta | GCST90274813 | IL4 | Simple_mode | 9 | 0.0200527143940415 | 0.0959504134613018 | 0.834455740123078 | 1.02025512073969 | 0.845-1.231 | 2.47993698857671 | 8 | 0.962659947923972 | 0.0091764051459878 | 0.423108863885495 | 95.8578790229459 | 21.5391862366495 | 19.5722240025637 | 0.965473577450087 |
| HFrEFmeta | GCST90274813 | IL4 | Weighted_median | 9 | 0.0037657821947294 | 0.0631271237593958 | 0.952431250083738 | 1.00377288166138 | 0.887-1.136 | 2.47993698857671 | 8 | 0.962659947923972 | 0.0091764051459878 | 0.423108863885495 | 95.8578790229459 | 21.5391862366495 | 19.5722240025637 | 0.965473577450087 |
| HFrEFmeta | GCST90274813 | IL4 | Weighted_mode | 9 | -0.00449094060261 | 0.0915068961226475 | 0.960857439196688 | 0.995519128592113 | 0.832-1.191 | 2.47993698857671 | 8 | 0.962659947923972 | 0.0091764051459878 | 0.423108863885495 | 95.8578790229459 | 21.5391862366495 | 19.5722240025637 | 0.965473577450087 |
| HFrEFmeta | GCST90274814 | IL5 | Egger | 8 | 0.139234657756684 | 0.134364926116481 | 0.30008898641879 | 1.14939378252737 | 0.883-1.496 | 6.77876804613255 | 7 | 0.452272372123715 | -0.0125811435329501 | 0.317819106263727 | 95.7018488080156 | 21.2972722717898 | 19.5758501112779 | 0.95419752608832 |
| HFrEFmeta | GCST90274814 | IL5 | IVW_FE | 8 | 0.0156635860573501 | 0.052459453116956 | 0.765256999214545 | 1.0157869030422 | 0.917-1.126 | 6.77876804613255 | 7 | 0.452272372123715 | -0.0125811435329501 | 0.317819106263727 | 95.7018488080156 | 21.2972722717898 | 19.5758501112779 | 0.95419752608832 |
| HFrEFmeta | GCST90274814 | IL5 | IVW_RE | 8 | 0.0156635860573501 | 0.052459453116956 | 0.765256999214545 | 1.0157869030422 | 0.917-1.126 | 6.77876804613255 | 7 | 0.452272372123715 | -0.0125811435329501 | 0.317819106263727 | 95.7018488080156 | 21.2972722717898 | 19.5758501112779 | 0.95419752608832 |
| HFrEFmeta | GCST90274814 | IL5 | Simple_mode | 8 | 0.065482213159989 | 0.10128104184778 | 0.517929903202435 | 1.06767374660249 | 0.875-1.302 | 6.77876804613255 | 7 | 0.452272372123715 | -0.0125811435329501 | 0.317819106263727 | 95.7018488080156 | 21.2972722717898 | 19.5758501112779 | 0.95419752608832 |
| HFrEFmeta | GCST90274814 | IL5 | Weighted_median | 8 | 0.066232792358234 | 0.0707151366224687 | 0.348957108716624 | 1.06847542112968 | 0.930-1.227 | 6.77876804613255 | 7 | 0.452272372123715 | -0.0125811435329501 | 0.317819106263727 | 95.7018488080156 | 21.2972722717898 | 19.5758501112779 | 0.95419752608832 |
| HFrEFmeta | GCST90274814 | IL5 | Weighted_mode | 8 | 0.0668737859808004 | 0.086275850076664 | 0.438271157857704 | 1.06916052661116 | 0.903-1.266 | 6.77876804613255 | 7 | 0.452272372123715 | -0.0125811435329501 | 0.317819106263727 | 95.7018488080156 | 21.2972722717898 | 19.5758501112779 | 0.95419752608832 |
| HFrEFmeta | GCST90274815 | IL6 | Egger | 7 | -0.200879462123103 | 0.11562160554769 | 0.0823189030525793 | 0.818011026923966 | 0.652-1.026 | 10.2663243685041 | 6 | 0.113875333449087 | 0.0105949676442994 | 0.462366642659724 | 96.9784851859129 | 47.73514368855 | 20.5424149888722 | 0.683259257019676 |
| HFrEFmeta | GCST90274815 | IL6 | IVW_FE | 7 | -0.127807825290557 | 0.0433564755567806 | 0.0032000568846895 | 0.880022480960159 | 0.808-0.958 | 10.2663243685041 | 6 | 0.113875333449087 | 0.0105949676442994 | 0.462366642659724 | 96.9784851859129 | 47.73514368855 | 20.5424149888722 | 0.683259257019676 |
| HFrEFmeta | GCST90274815 | IL6 | IVW_RE | 7 | -0.127807825290557 | 0.0567134199381889 | 0.0242230508471008 | 0.880022480960159 | 0.787-0.983 | 10.2663243685041 | 6 | 0.113875333449087 | 0.0105949676442994 | 0.462366642659724 | 96.9784851859129 | 47.73514368855 | 20.5424149888722 | 0.683259257019676 |
| HFrEFmeta | GCST90274815 | IL6 | Simple_mode | 7 | -0.134014510854886 | 0.108359224018654 | 0.216175658272744 | 0.8745773736459 | 0.707-1.082 | 10.2663243685041 | 6 | 0.113875333449087 | 0.0105949676442994 | 0.462366642659724 | 96.9784851859129 | 47.73514368855 | 20.5424149888722 | 0.683259257019676 |
| HFrEFmeta | GCST90274815 | IL6 | Weighted_median | 7 | -0.166669934463426 | 0.0546839081354011 | 0.0023046271562288 | 0.846478958764897 | 0.760-0.942 | 10.2663243685041 | 6 | 0.113875333449087 | 0.0105949676442994 | 0.462366642659724 | 96.9784851859129 | 47.73514368855 | 20.5424149888722 | 0.683259257019676 |
| HFrEFmeta | GCST90274815 | IL6 | Weighted_mode | 7 | -0.188218995705606 | 0.0541270993019961 | 0.0005063918782012 | 0.82843326403856 | 0.745-0.921 | 10.2663243685041 | 6 | 0.113875333449087 | 0.0105949676442994 | 0.462366642659724 | 96.9784851859129 | 47.73514368855 | 20.5424149888722 | 0.683259257019676 |
| HFrEFmeta | GCST90274816 | IL7 | Egger | 12 | 0.0345947155437403 | 0.18821585796333 | 0.854167684950078 | 1.03520007327067 | 0.716-1.497 | 9.31343143659597 | 11 | 0.592985614620281 | 0.0034837653557401 | 0.820955885685435 | 95.7307014923447 | 21.7606996104146 | 19.6410123966942 | 0.809480219636278 |
| HFrEFmeta | GCST90274816 | IL7 | IVW_FE | 12 | 0.0756635577169506 | 0.049949177930654 | 0.129820306716316 | 1.07859962658439 | 0.978-1.190 | 9.31343143659597 | 11 | 0.592985614620281 | 0.0034837653557401 | 0.820955885685435 | 95.7307014923447 | 21.7606996104146 | 19.6410123966942 | 0.809480219636278 |
| HFrEFmeta | GCST90274816 | IL7 | IVW_RE | 12 | 0.0756635577169506 | 0.049949177930654 | 0.129820306716316 | 1.07859962658439 | 0.978-1.190 | 9.31343143659597 | 11 | 0.592985614620281 | 0.0034837653557401 | 0.820955885685435 | 95.7307014923447 | 21.7606996104146 | 19.6410123966942 | 0.809480219636278 |
| HFrEFmeta | GCST90274816 | IL7 | Simple_mode | 12 | 0.0288108475620768 | 0.111978027684522 | 0.7969547680055 | 1.02922989471798 | 0.826-1.282 | 9.31343143659597 | 11 | 0.592985614620281 | 0.0034837653557401 | 0.820955885685435 | 95.7307014923447 | 21.7606996104146 | 19.6410123966942 | 0.809480219636278 |
| HFrEFmeta | GCST90274816 | IL7 | Weighted_median | 12 | 0.0413735712484402 | 0.0692467928002577 | 0.550186980255595 | 1.04224138424438 | 0.910-1.194 | 9.31343143659597 | 11 | 0.592985614620281 | 0.0034837653557401 | 0.820955885685435 | 95.7307014923447 | 21.7606996104146 | 19.6410123966942 | 0.809480219636278 |
| HFrEFmeta | GCST90274816 | IL7 | Weighted_mode | 12 | 0.0330574919209057 | 0.101734196431765 | 0.745226615442748 | 1.0336099617553 | 0.847-1.262 | 9.31343143659597 | 11 | 0.592985614620281 | 0.0034837653557401 | 0.820955885685435 | 95.7307014923447 | 21.7606996104146 | 19.6410123966942 | 0.809480219636278 |
| HFrEFmeta | GCST90274833 | KITLG | Egger | 31 | 0.0356071799892463 | 0.0493065387540446 | 0.470196487254322 | 1.0362487073016 | 0.941-1.141 | 38.7297917043311 | 30 | 0.131898240447106 | -0.0032008446941019 | 0.505449596578129 | 97.6770790831825 | 42.0391627187883 | 19.8321777777778 | 0.95419752608832 |
| HFrEFmeta | GCST90274833 | KITLG | IVW_FE | 31 | 0.007696987901574 | 0.0226462572915326 | 0.733947631190874 | 1.00772668585899 | 0.964-1.053 | 38.7297917043311 | 30 | 0.131898240447106 | -0.0032008446941019 | 0.505449596578129 | 97.6770790831825 | 42.0391627187883 | 19.8321777777778 | 0.95419752608832 |
| HFrEFmeta | GCST90274833 | KITLG | IVW_RE | 31 | 0.007696987901574 | 0.0257311022412503 | 0.764839573373715 | 1.00772668585899 | 0.958-1.060 | 38.7297917043311 | 30 | 0.131898240447106 | -0.0032008446941019 | 0.505449596578129 | 97.6770790831825 | 42.0391627187883 | 19.8321777777778 | 0.95419752608832 |
| HFrEFmeta | GCST90274833 | KITLG | Simple_mode | 31 | -0.0098010799858394 | 0.0701981709313776 | 0.88896010981867 | 0.990246794065142 | 0.863-1.136 | 38.7297917043311 | 30 | 0.131898240447106 | -0.0032008446941019 | 0.505449596578129 | 97.6770790831825 | 42.0391627187883 | 19.8321777777778 | 0.95419752608832 |
| HFrEFmeta | GCST90274833 | KITLG | Weighted_median | 31 | -0.0184572321323585 | 0.0342756918154135 | 0.590236494447938 | 0.981712059425404 | 0.918-1.050 | 38.7297917043311 | 30 | 0.131898240447106 | -0.0032008446941019 | 0.505449596578129 | 97.6770790831825 | 42.0391627187883 | 19.8321777777778 | 0.95419752608832 |
| HFrEFmeta | GCST90274833 | KITLG | Weighted_mode | 31 | -0.0125058250498368 | 0.0386200724786767 | 0.74607679981312 | 0.987572047820731 | 0.916-1.065 | 38.7297917043311 | 30 | 0.131898240447106 | -0.0032008446941019 | 0.505449596578129 | 97.6770790831825 | 42.0391627187883 | 19.8321777777778 | 0.95419752608832 |
| HFrEFmeta | GCST90274819 | LIF | Egger | 11 | -0.285469212116709 | 0.148851356303974 | 0.055134602430629 | 0.751661482888105 | 0.561-1.006 | 10.3210592581955 | 10 | 0.412791536045431 | 0.0228272990572061 | 0.0439602652890183 | 95.2369516493616 | 21.1144994356634 | 19.5636094674556 | 0.98128991689426 |
| HFrEFmeta | GCST90274819 | LIF | IVW_FE | 11 | -0.0013734894796511 | 0.0476230273146508 | 0.976991505886418 | 0.998627453325331 | 0.910-1.096 | 10.3210592581955 | 10 | 0.412791536045431 | 0.0228272990572061 | 0.0439602652890183 | 95.2369516493616 | 21.1144994356634 | 19.5636094674556 | 0.98128991689426 |
| HFrEFmeta | GCST90274819 | LIF | IVW_RE | 11 | -0.0013734894796511 | 0.0483814784059278 | 0.977352100337561 | 0.998627453325331 | 0.908-1.098 | 10.3210592581955 | 10 | 0.412791536045431 | 0.0228272990572061 | 0.0439602652890183 | 95.2369516493616 | 21.1144994356634 | 19.5636094674556 | 0.98128991689426 |
| HFrEFmeta | GCST90274819 | LIF | Simple_mode | 11 | 0.0288515209570582 | 0.109551612143958 | 0.792273059021623 | 1.02927175784336 | 0.830-1.276 | 10.3210592581955 | 10 | 0.412791536045431 | 0.0228272990572061 | 0.0439602652890183 | 95.2369516493616 | 21.1144994356634 | 19.5636094674556 | 0.98128991689426 |
| HFrEFmeta | GCST90274819 | LIF | Weighted_median | 11 | 0.0405281669891974 | 0.0664423671826939 | 0.541878527281151 | 1.04136064128336 | 0.914-1.186 | 10.3210592581955 | 10 | 0.412791536045431 | 0.0228272990572061 | 0.0439602652890183 | 95.2369516493616 | 21.1144994356634 | 19.5636094674556 | 0.98128991689426 |

| outcome | gcst | gene | method | n_iv | beta | se | p | OR | OR_95CI | Q | Q_df | Q_p | egger_intercept | egger_intercept_p | I2_GX | mean_F | min_F | FDR |
|---|---|---|---|---|---|---|---|---|---|---|---|---|---|---|---|---|---|---|
| HFrEFmeta | GCST90274819 | LIF | Weighted_mode | 11 | 0.0356183184740446 | 0.11103222645275 | 0.748367554875831 | 1.03626024960636 | 0.834-1.288 | 10.3210592581955 | 10 | 0.412791536045431 | 0.0228272990572061 | 0.0439602652890183 | 95.2369516493616 | 21.1144994356634 | 19.5636094674556 | 0.98128991689426 |
| HFrEFmeta | GCST90274820 | LIFR | Egger | 13 | -0.224697914217624 | 0.0535361438073396 | 2.70324153328616E-05 | 0.798757475594356 | 0.719-0.887 | 14.1477866806633 | 12 | 0.291370648665787 | 0.0148580407705041 | 0.0083670679037284 | 98.0273550227352 | 46.8564985259006 | 19.571776 | 0.106028998196446 |
| HFrEFmeta | GCST90274820 | LIFR | IVW_FE | 13 | -0.109947440729074 | 0.031182598820354 | 0.0004220097318315 | 0.895881220922933 | 0.843-0.952 | 14.1477866806633 | 12 | 0.291370648665787 | 0.0148580407705041 | 0.0083670679037284 | 98.0273550227352 | 46.8564985259006 | 19.571776 | 0.106028998196446 |
| HFrEFmeta | GCST90274820 | LIFR | IVW_RE | 13 | -0.109947440729074 | 0.0338583613603616 | 0.0011651538263345 | 0.895881220922933 | 0.838-0.957 | 14.1477866806633 | 12 | 0.291370648665787 | 0.0148580407705041 | 0.0083670679037284 | 98.0273550227352 | 46.8564985259006 | 19.571776 | 0.106028998196446 |
| HFrEFmeta | GCST90274820 | LIFR | Simple_mode | 13 | -0.105347043753008 | 0.103509442831842 | 0.308795363183246 | 0.900012124796009 | 0.735-1.102 | 14.1477866806633 | 12 | 0.291370648665787 | 0.0148580407705041 | 0.0083670679037284 | 98.0273550227352 | 46.8564985259006 | 19.571776 | 0.106028998196446 |
| HFrEFmeta | GCST90274820 | LIFR | Weighted_median | 13 | -0.175473400355605 | 0.0398678219170835 | 1.07564970755693E-05 | 0.839059715566692 | 0.776-0.907 | 14.1477866806633 | 12 | 0.291370648665787 | 0.0148580407705041 | 0.0083670679037284 | 98.0273550227352 | 46.8564985259006 | 19.571776 | 0.106028998196446 |
| HFrEFmeta | GCST90274820 | LIFR | Weighted_mode | 13 | -0.170041923864204 | 0.0399691978445412 | 2.09681361877008E-05 | 0.843629447648586 | 0.780-0.912 | 14.1477866806633 | 12 | 0.291370648665787 | 0.0148580407705041 | 0.0083670679037284 | 98.0273550227352 | 46.8564985259006 | 19.571776 | 0.106028998196446 |
| HFrEFmeta | GCST90274840 | LTA | Egger | 10 | -0.0038073107394588 | 0.0227059023870316 | 0.866835549885127 | 0.996199927878605 | 0.953-1.042 | 17.6903788564436 | 9 | 0.0389404290439824 | -0.0086097002631343 | 0.200482871111981 | 99.7102329850978 | 314.928968030996 | 19.69140625 | 0.809480219636278 |
| HFrEFmeta | GCST90274840 | LTA | IVW_FE | 10 | -0.0188370228135319 | 0.0143459898832343 | 0.189165612005232 | 0.981339285126222 | 0.954-1.009 | 17.6903788564436 | 9 | 0.0389404290439824 | -0.0086097002631343 | 0.200482871111981 | 99.7102329850978 | 314.928968030996 | 19.69140625 | 0.809480219636278 |
| HFrEFmeta | GCST90274840 | LTA | IVW_RE | 10 | -0.0188370228135319 | 0.0201130453316874 | 0.348986238522583 | 0.981339285126222 | 0.943-1.021 | 17.6903788564436 | 9 | 0.0389404290439824 | -0.0086097002631343 | 0.200482871111981 | 99.7102329850978 | 314.928968030996 | 19.69140625 | 0.809480219636278 |
| HFrEFmeta | GCST90274840 | LTA | Simple_mode | 10 | -0.0817110937459165 | 0.0866757106601445 | 0.34582315021521 | 0.921538158378453 | 0.778-1.092 | 17.6903788564436 | 9 | 0.0389404290439824 | -0.0086097002631343 | 0.200482871111981 | 99.7102329850978 | 314.928968030996 | 19.69140625 | 0.809480219636278 |
| HFrEFmeta | GCST90274840 | LTA | Weighted_median | 10 | -0.0086048791314695 | 0.0156132952649007 | 0.581547910652363 | 0.991432036879143 | 0.962-1.022 | 17.6903788564436 | 9 | 0.0389404290439824 | -0.0086097002631343 | 0.200482871111981 | 99.7102329850978 | 314.928968030996 | 19.69140625 | 0.809480219636278 |
| HFrEFmeta | GCST90274840 | LTA | Weighted_mode | 10 | -0.0033890113659009 | 0.0149175444467674 | 0.820281505266179 | 0.996616724851253 | 0.968-1.026 | 17.6903788564436 | 9 | 0.0389404290439824 | -0.0086097002631343 | 0.200482871111981 | 99.7102329850978 | 314.928968030996 | 19.69140625 | 0.809480219636278 |
| HFrEFmeta | GCST90274826 | MMP1 | Egger | 13 | -0.0091353403979936 | 0.0882001716108499 | 0.917506559450664 | 0.990906260049638 | 0.834-1.178 | 8.25164352626905 | 12 | 0.765169046691559 | -0.0040856261471356 | 0.598119416824492 | 96.669709189588 | 28.0129359778016 | 19.8795296511957 | 0.809480219636278 |
| HFrEFmeta | GCST90274826 | MMP1 | IVW_FE | 13 | -0.0507220383748549 | 0.0394292761174119 | 0.198301573586476 | 0.950542848249962 | 0.880-1.027 | 8.25164352626905 | 12 | 0.765169046691559 | -0.0040856261471356 | 0.598119416824492 | 96.669709189588 | 28.0129359778016 | 19.8795296511957 | 0.809480219636278 |
| HFrEFmeta | GCST90274826 | MMP1 | IVW_RE | 13 | -0.0507220383748549 | 0.0394292761174119 | 0.198301573586476 | 0.950542848249962 | 0.880-1.027 | 8.25164352626905 | 12 | 0.765169046691559 | -0.0040856261471356 | 0.598119416824492 | 96.669709189588 | 28.0129359778016 | 19.8795296511957 | 0.809480219636278 |
| HFrEFmeta | GCST90274826 | MMP1 | Simple_mode | 13 | -0.0639217843255192 | 0.0785638388379692 | 0.415857762260151 | 0.938078369093722 | 0.804-1.094 | 8.25164352626905 | 12 | 0.765169046691559 | -0.0040856261471356 | 0.598119416824492 | 96.669709189588 | 28.0129359778016 | 19.8795296511957 | 0.809480219636278 |
| HFrEFmeta | GCST90274826 | MMP1 | Weighted_median | 13 | -0.0491694480351822 | 0.0530788591341808 | 0.354265618144021 | 0.952019798145983 | 0.858-1.056 | 8.25164352626905 | 12 | 0.765169046691559 | -0.0040856261471356 | 0.598119416824492 | 96.669709189588 | 28.0129359778016 | 19.8795296511957 | 0.809480219636278 |
| HFrEFmeta | GCST90274826 | MMP1 | Weighted_mode | 13 | -0.0418647124855113 | 0.0711424757600802 | 0.556221582848976 | 0.958999512457171 | 0.834-1.102 | 8.25164352626905 | 12 | 0.765169046691559 | -0.0040856261471356 | 0.598119416824492 | 96.669709189588 | 28.0129359778016 | 19.8795296511957 | 0.809480219636278 |
| HFrEFmeta | GCST90274827 | MMP10 | Egger | 7 | 0.122316828957901 | 0.283727046572185 | 0.666390281261641 | 1.13011209730375 | 0.648-1.971 | 0.974721983437609 | 6 | 0.98655242498733 | -0.0167413074006069 | 0.441940931803684 | 95.9817232208048 | 21.3462086930015 | 19.6410123966942 | 0.809480219636278 |
| HFrEFmeta | GCST90274827 | MMP10 | IVW_FE | 7 | -0.0895475385576103 | 0.0676864940306914 | 0.185843696131959 | 0.914344797458288 | 0.801-1.044 | 0.974721983437609 | 6 | 0.98655242498733 | -0.0167413074006069 | 0.441940931803684 | 95.9817232208048 | 21.3462086930015 | 19.6410123966942 | 0.809480219636278 |
| HFrEFmeta | GCST90274827 | MMP10 | IVW_RE | 7 | -0.0895475385576103 | 0.0676864940306914 | 0.185843696131959 | 0.914344797458288 | 0.801-1.044 | 0.974721983437609 | 6 | 0.98655242498733 | -0.0167413074006069 | 0.441940931803684 | 95.9817232208048 | 21.3462086930015 | 19.6410123966942 | 0.809480219636278 |
| HFrEFmeta | GCST90274827 | MMP10 | Simple_mode | 7 | -0.0568719081019348 | 0.112439872066903 | 0.612998177395738 | 0.94471507196333 | 0.758-1.178 | 0.974721983437609 | 6 | 0.98655242498733 | -0.0167413074006069 | 0.441940931803684 | 95.9817232208048 | 21.3462086930015 | 19.6410123966942 | 0.809480219636278 |
| HFrEFmeta | GCST90274827 | MMP10 | Weighted_median | 7 | -0.0627562403690411 | 0.0836601729452573 | 0.453174722394199 | 0.939172378101465 | 0.797-1.107 | 0.974721983437609 | 6 | 0.98655242498733 | -0.0167413074006069 | 0.441940931803684 | 95.9817232208048 | 21.3462086930015 | 19.6410123966942 | 0.809480219636278 |
| HFrEFmeta | GCST90274827 | MMP10 | Weighted_mode | 7 | -0.0568719081019348 | 0.111062281413557 | 0.608600471694807 | 0.94471507196333 | 0.760-1.174 | 0.974721983437609 | 6 | 0.98655242498733 | -0.0167413074006069 | 0.441940931803684 | 95.9817232208048 | 21.3462086930015 | 19.6410123966942 | 0.809480219636278 |
| HFrEFmeta | GCST90274762 | NGF | Egger | 13 | 0.078136567727971 | 0.115745234877877 | 0.499628921318598 | 1.08127031521757 | 0.862-1.357 | 15.7626761579692 | 12 | 0.202349325161605 | -0.0069009767882007 | 0.565400883796888 | 95.0841999455464 | 22.4331659717643 | 20.3156507917619 | 0.95419752608832 |
| HFrEFmeta | GCST90274762 | NGF | IVW_FE | 13 | 0.0189284625268733 | 0.0447669341998426 | 0.672424843795966 | 1.01910874154543 | 0.933-1.113 | 15.7626761579692 | 12 | 0.202349325161605 | -0.0069009767882007 | 0.565400883796888 | 95.0841999455464 | 22.4331659717643 | 20.3156507917619 | 0.95419752608832 |
| HFrEFmeta | GCST90274762 | NGF | IVW_RE | 13 | 0.0189284625268733 | 0.0513076007830765 | 0.712186448201997 | 1.01910874154543 | 0.922-1.127 | 15.7626761579692 | 12 | 0.202349325161605 | -0.0069009767882007 | 0.565400883796888 | 95.0841999455464 | 22.4331659717643 | 20.3156507917619 | 0.95419752608832 |
| HFrEFmeta | GCST90274762 | NGF | Simple_mode | 13 | 0.0703938699056789 | 0.124468578711075 | 0.57169609155063 | 1.07293069315231 | 0.841-1.369 | 15.7626761579692 | 12 | 0.202349325161605 | -0.0069009767882007 | 0.565400883796888 | 95.0841999455464 | 22.4331659717643 | 20.3156507917619 | 0.95419752608832 |
| HFrEFmeta | GCST90274762 | NGF | Weighted_median | 13 | 0.0428584369446795 | 0.0654799037305812 | 0.51277162978014 | 1.04379012227247 | 0.918-1.187 | 15.7626761579692 | 12 | 0.202349325161605 | -0.0069009767882007 | 0.565400883796888 | 95.0841999455464 | 22.4331659717643 | 20.3156507917619 | 0.95419752608832 |
| HFrEFmeta | GCST90274762 | NGF | Weighted_mode | 13 | 0.0781493818443612 | 0.117538764234328 | 0.506126115306622 | 1.08128417083001 | 0.859-1.361 | 15.7626761579692 | 12 | 0.202349325161605 | -0.0069009767882007 | 0.565400883796888 | 95.0841999455464 | 22.4331659717643 | 20.3156507917619 | 0.95419752608832 |
| HFrEFmeta | GCST90274828 | NRTN | Egger | 4 | 0.464756327945094 | 0.232924646692359 | 0.0460093367542001 | 1.59162630677819 | 1.008-2.513 | 2.91574157478655 | 3 | 0.40479943689798 | -0.0294421284930402 | 0.100382268668131 | 93.7459780994946 | 21.9616246945877 | 19.7825796391178 | 0.809480219636278 |
| HFrEFmeta | GCST90274828 | NRTN | IVW_FE | 4 | 0.104382333734294 | 0.0783867184726603 | 0.182980846296331 | 1.11002477371161 | 0.952-1.294 | 2.91574157478655 | 3 | 0.40479943689798 | -0.0294421284930402 | 0.100382268668131 | 93.7459780994946 | 21.9616246945877 | 19.7825796391178 | 0.809480219636278 |
| HFrEFmeta | GCST90274828 | NRTN | IVW_RE | 4 | 0.104382333734294 | 0.0783867184726603 | 0.182980846296331 | 1.11002477371161 | 0.952-1.294 | 2.91574157478655 | 3 | 0.40479943689798 | -0.0294421284930402 | 0.100382268668131 | 93.7459780994946 | 21.9616246945877 | 19.7825796391178 | 0.809480219636278 |
| HFrEFmeta | GCST90274828 | NRTN | Simple_mode | 4 | 0.0103763904314449 | 0.13665880388634 | 0.939475444418874 | 1.0104304118581 | 0.773-1.321 | 2.91574157478655 | 3 | 0.40479943689798 | -0.0294421284930402 | 0.100382268668131 | 93.7459780994946 | 21.9616246945877 | 19.7825796391178 | 0.809480219636278 |
| HFrEFmeta | GCST90274828 | NRTN | Weighted_median | 4 | 0.015357130192416 | 0.102875867249636 | 0.881334071103709 | 1.01547565688228 | 0.830-1.242 | 2.91574157478655 | 3 | 0.40479943689798 | -0.0294421284930402 | 0.100382268668131 | 93.7459780994946 | 21.9616246945877 | 19.7825796391178 | 0.809480219636278 |
| HFrEFmeta | GCST90274828 | NRTN | Weighted_mode | 4 | 0.0110817768705304 | 0.149076977533408 | 0.94074308220819 | 1.01114340720732 | 0.755-1.354 | 2.91574157478655 | 3 | 0.40479943689798 | -0.0294421284930402 | 0.100382268668131 | 93.7459780994946 | 21.9616246945877 | 19.7825796391178 | 0.809480219636278 |
| HFrEFmeta | GCST90274829 | NTF3 | Egger | 12 | -0.0420804958586215 | 0.149797761209891 | 0.778775299596508 | 0.958792598632646 | 0.715-1.286 | 9.3958024718014 | 11 | 0.585407969005363 | 0.0092559221856423 | 0.493814772564605 | 94.9683046639034 | 24.0319306032925 | 19.5347321110716 | 0.809480219636278 |
| HFrEFmeta | GCST90274829 | NTF3 | IVW_FE | 12 | 0.0544725361164022 | 0.0502810515609997 | 0.278648167940334 | 1.05598347460825 | 0.957-1.165 | 9.3958024718014 | 11 | 0.585407969005363 | 0.0092559221856423 | 0.493814772564605 | 94.9683046639034 | 24.0319306032925 | 19.5347321110716 | 0.809480219636278 |
| HFrEFmeta | GCST90274829 | NTF3 | IVW_RE | 12 | 0.0544725361164022 | 0.0502810515609997 | 0.278648167940334 | 1.05598347460825 | 0.957-1.165 | 9.3958024718014 | 11 | 0.585407969005363 | 0.0092559221856423 | 0.493814772564605 | 94.9683046639034 | 24.0319306032925 | 19.5347321110716 | 0.809480219636278 |
| HFrEFmeta | GCST90274829 | NTF3 | Simple_mode | 12 | 0.0668173444163199 | 0.10327212950856 | 0.51763020988307 | 1.06910018322131 | 0.873-1.309 | 9.3958024718014 | 11 | 0.585407969005363 | 0.0092559221856423 | 0.493814772564605 | 94.9683046639034 | 24.0319306032925 | 19.5347321110716 | 0.809480219636278 |
| HFrEFmeta | GCST90274829 | NTF3 | Weighted_median | 12 | 0.0631808326020146 | 0.067405671633759 | 0.348592845535616 | 1.06521944822033 | 0.933-1.216 | 9.3958024718014 | 11 | 0.585407969005363 | 0.0092559221856423 | 0.493814772564605 | 94.9683046639034 | 24.0319306032925 | 19.5347321110716 | 0.809480219636278 |
| HFrEFmeta | GCST90274829 | NTF3 | Weighted_mode | 12 | 0.0650559491026614 | 0.0947095052896991 | 0.492145814025929 | 1.0672187326443 | 0.886-1.285 | 9.3958024718014 | 11 | 0.585407969005363 | 0.0092559221856423 | 0.493814772564605 | 94.9683046639034 | 24.0319306032925 | 19.5347321110716 | 0.809480219636278 |
| HFrEFmeta | GCST90274831 | OSM | Egger | 13 | 0.048967912677285 | 0.0968742051693923 | 0.613222181159879 | 1.05018665252136 | 0.869-1.270 | 13.0588082697875 | 12 | 0.364780779670648 | -0.0078722891569302 | 0.42393374481517 | 96.6412078202173 | 30.4127506961317 | 20.1197752572989 | 0.909847050368547 |
| HFrEFmeta | GCST90274831 | OSM | IVW_FE | 13 | -0.0209297850499471 | 0.0394192860278534 | 0.59545140398002 | 0.979287722794047 | 0.906-1.058 | 13.0588082697875 | 12 | 0.364780779670648 | -0.0078722891569302 | 0.42393374481517 | 96.6412078202173 | 30.4127506961317 | 20.1197752572989 | 0.909847050368547 |
| HFrEFmeta | GCST90274831 | OSM | IVW_RE | 13 | -0.0209297850499471 | 0.041121590479816 | 0.610771051144221 | 0.979287722794047 | 0.903-1.061 | 13.0588082697875 | 12 | 0.364780779670648 | -0.0078722891569302 | 0.42393374481517 | 96.6412078202173 | 30.4127506961317 | 20.1197752572989 | 0.909847050368547 |
| HFrEFmeta | GCST90274831 | OSM | Simple_mode | 13 | 0.0547342196377317 | 0.0818579711674724 | 0.503719648624693 | 1.05625984424146 | 0.900-1.240 | 13.0588082697875 | 12 | 0.364780779670648 | -0.0078722891569302 | 0.42393374481517 | 96.6412078202173 | 30.4127506961317 | 20.1197752572989 | 0.909847050368547 |
| HFrEFmeta | GCST90274831 | OSM | Weighted_median | 13 | 0.0025628964869942 | 0.0537103447269729 | 0.961941785974613 | 1.0025661835137 | 0.902-1.114 | 13.0588082697875 | 12 | 0.364780779670648 | -0.0078722891569302 | 0.42393374481517 | 96.6412078202173 | 30.4127506961317 | 20.1197752572989 | 0.909847050368547 |
| HFrEFmeta | GCST90274831 | OSM | Weighted_mode | 13 | 0.0331845809171219 | 0.072958376456546 | 0.64922244796415 | 1.03374133055541 | 0.896-1.193 | 13.0588082697875 | 12 | 0.364780779670648 | -0.0078722891569302 | 0.42393374481517 | 96.6412078202173 | 30.4127506961317 | 20.1197752572989 | 0.909847050368547 |
| HFrEFmeta | GCST90274847 | PLAU | Egger | 18 | -0.156302086299757 | 0.0831384081324113 | 0.060104997762918 | 0.855300776694557 | 0.727-1.007 | 13.8310032362484 | 17 | 0.67902640227671 | 0.0140661814903271 | 0.0574097288804558 | 95.2907396386814 | 29.4940834250598 | 19.6020421436004 | 0.95419752608832 |
| HFrEFmeta | GCST90274847 | PLAU | IVW_FE | 18 | -0.0112097049581877 | 0.0328871669955216 | 0.733213895609926 | 0.988852889676984 | 0.927-1.055 | 13.8310032362484 | 17 | 0.67902640227671 | 0.0140661814903271 | 0.0574097288804558 | 95.2907396386814 | 29.4940834250598 | 19.6020421436004 | 0.95419752608832 |
| HFrEFmeta | GCST90274847 | PLAU | IVW_RE | 18 | -0.0112097049581877 | 0.0328871669955216 | 0.733213895609926 | 0.988852889676984 | 0.927-1.055 | 13.8310032362484 | 17 | 0.67902640227671 | 0.0140661814903271 | 0.0574097288804558 | 95.2907396386814 | 29.4940834250598 | 19.6020421436004 | 0.95419752608832 |
| HFrEFmeta | GCST90274847 | PLAU | Simple_mode | 18 | -0.0069497685964893 | 0.0876342342537289 | 0.936790613463035 | 0.993074325197542 | 0.836-1.179 | 13.8310032362484 | 17 | 0.67902640227671 | 0.0140661814903271 | 0.0574097288804558 | 95.2907396386814 | 29.4940834250598 | 19.6020421436004 | 0.95419752608832 |
| HFrEFmeta | GCST90274847 | PLAU | Weighted_median | 18 | -0.0376646864737978 | 0.0465378452983828 | 0.418322733239395 | 0.963035805689572 | 0.879-1.055 | 13.8310032362484 | 17 | 0.67902640227671 | 0.0140661814903271 | 0.0574097288804558 | 95.2907396386814 | 29.4940834250598 | 19.6020421436004 | 0.95419752608832 |
| HFrEFmeta | GCST90274847 | PLAU | Weighted_mode | 18 | -0.082472033108712 | 0.0641083496427183 | 0.198286892065049 | 0.920837190450292 | 0.812-1.044 | 13.8310032362484 | 17 | 0.67902640227671 | 0.0140661814903271 | 0.0574097288804558 | 95.2907396386814 | 29.4940834250598 | 19.6020421436004 | 0.95419752608832 |
| HFrEFmeta | GCST90274786 | S100A12 | Egger | 10 | -0.0785483153226245 | 0.0986124819183516 | 0.425721010817821 | 0.924457393395308 | 0.762-1.122 | 6.87439285998483 | 9 | 0.650195116059251 | 0.00797835197345 | 0.401427271666968 | 97.6746157482161 | 38.9788213653133 | 19.9511111111111 | 0.98128991689426 |
| HFrEFmeta | GCST90274786 | S100A12 | IVW_FE | 10 | -0.0034493763818995 | 0.0413980876770592 | 0.933595413141006 | 0.99655656588248 | 0.919-1.081 | 6.87439285998483 | 9 | 0.650195116059251 | 0.00797835197345 | 0.401427271666968 | 97.6746157482161 | 38.9788213653133 | 19.9511111111111 | 0.98128991689426 |
| HFrEFmeta | GCST90274786 | S100A12 | IVW_RE | 10 | -0.0034493763818995 | 0.0413980876770592 | 0.933595413141006 | 0.99655656588248 | 0.919-1.081 | 6.87439285998483 | 9 | 0.650195116059251 | 0.00797835197345 | 0.401427271666968 | 97.6746157482161 | 38.9788213653133 | 19.9511111111111 | 0.98128991689426 |
| HFrEFmeta | GCST90274786 | S100A12 | Simple_mode | 10 | -0.0146271399495261 | 0.0821444801623894 | 0.858671134302257 | 0.985479316976502 | 0.839-1.158 | 6.87439285998483 | 9 | 0.650195116059251 | 0.00797835197345 | 0.401427271666968 | 97.6746157482161 | 38.9788213653133 | 19.9511111111111 | 0.98128991689426 |
| HFrEFmeta | GCST90274786 | S100A12 | Weighted_median | 10 | -0.0328685628656105 | 0.0539597032910243 | 0.542437183269779 | 0.967665738442545 | 0.871-1.076 | 6.87439285998483 | 9 | 0.650195116059251 | 0.00797835197345 | 0.401427271666968 | 97.6746157482161 | 38.9788213653133 | 19.9511111111111 | 0.98128991689426 |
| HFrEFmeta | GCST90274786 | S100A12 | Weighted_mode | 10 | -0.0255872777887479 | 0.054593367282517 | 0.639292381931261 | 0.974737302336787 | 0.876-1.085 | 6.87439285998483 | 9 | 0.650195116059251 | 0.00797835197345 | 0.401427271666968 | 97.6746157482161 | 38.9788213653133 | 19.9511111111111 | 0.98128991689426 |
| HFrEFmeta | GCST90274834 | SIRT2 | Egger | 5 | 0.354177832533224 | 0.51596473305545 | 0.492436908264922 | 1.42500857683378 | 0.518-3.918 | 5.83949072158018 | 4 | 0.211460159778812 | -0.021223272657372 | 0.557063837444376 | 94.7497159818234 | 20.6118693831831 | 19.5758501112779 | 0.909847050368547 |
| HFrEFmeta | GCST90274834 | SIRT2 | IVW_FE | 5 | 0.0579188483840334 | 0.0817868078604696 | 0.47884056939499 | 1.05962900161525 | 0.903-1.244 | 5.83949072158018 | 4 | 0.211460159778812 | -0.021223272657372 | 0.557063837444376 | 94.7497159818234 | 20.6118693831831 | 19.5758501112779 | 0.909847050368547 |
| HFrEFmeta | GCST90274834 | SIRT2 | IVW_RE | 5 | 0.0579188483840334 | 0.0988190668906447 | 0.557801562061036 | 1.05962900161525 | 0.873-1.286 | 5.83949072158018 | 4 | 0.211460159778812 | -0.021223272657372 | 0.557063837444376 | 94.7497159818234 | 20.6118693831831 | 19.5758501112779 | 0.909847050368547 |
| HFrEFmeta | GCST90274834 | SIRT2 | Simple_mode | 5 | 0.111184578803279 | 0.176208386211573 | 0.528051333329442 | 1.11760117330478 | 0.791-1.579 | 5.83949072158018 | 4 | 0.211460159778812 | -0.021223272657372 | 0.557063837444376 | 94.7497159818234 | 20.6118693831831 | 19.5758501112779 | 0.909847050368547 |
| HFrEFmeta | GCST90274834 | SIRT2 | Weighted_median | 5 | 0.0603788476653129 | 0.116437886349465 | 0.60407469376084 | 1.06223889705193 | 0.845-1.335 | 5.83949072158018 | 4 | 0.211460159778812 | -0.021223272657372 | 0.557063837444376 | 94.7497159818234 | 20.6118693831831 | 19.5758501112779 | 0.909847050368547 |
| HFrEFmeta | GCST90274834 | SIRT2 | Weighted_mode | 5 | 0.0911933360579367 | 0.166350736071537 | 0.583555149428418 | 1.09548078072158 | 0.791-1.518 | 5.83949072158018 | 4 | 0.211460159778812 | -0.021223272657372 | 0.557063837444376 | 94.7497159818234 | 20.6118693831831 | 19.5758501112779 | 0.909847050368547 |
| HFrEFmeta | GCST90274835 | SLAMF1 | Egger | 12 | -0.0054734348843423 | 0.0802900311728045 | 0.945649678766797 | 0.994541517068423 | 0.850-1.164 | 9.14430979399684 | 11 | 0.608573776114008 | 0.0042848559500448 | 0.544172918415123 | 97.7020940231487 | 40.6224398912473 | 19.8092429981635 | 0.809480219636278 |
| HFrEFmeta | GCST90274835 | SLAMF1 | IVW_FE | 12 | 0.0373970801010976 | 0.0380834626144766 | 0.326111234518462 | 1.03810514990649 | 0.963-1.119 | 9.14430979399684 | 11 | 0.608573776114008 | 0.0042848559500448 | 0.544172918415123 | 97.7020940231487 | 40.6224398912473 | 19.8092429981635 | 0.809480219636278 |
| HFrEFmeta | GCST90274835 | SLAMF1 | IVW_RE | 12 | 0.0373970801010976 | 0.0380834626144766 | 0.326111234518462 | 1.03810514990649 | 0.963-1.119 | 9.14430979399684 | 11 | 0.608573776114008 | 0.0042848559500448 | 0.544172918415123 | 97.7020940231487 | 40.6224398912473 | 19.8092429981635 | 0.809480219636278 |
| HFrEFmeta | GCST90274835 | SLAMF1 | Simple_mode | 12 | -0.0144662083678336 | 0.0866838631606355 | 0.867460791290948 | 0.985637924483845 | 0.832-1.168 | 9.14430979399684 | 11 | 0.608573776114008 | 0.0042848559500448 | 0.544172918415123 | 97.7020940231487 | 40.6224398912473 | 19.8092429981635 | 0.809480219636278 |
| HFrEFmeta | GCST90274835 | SLAMF1 | Weighted_median | 12 | -0.0038549172153966 | 0.051704992436059 | 0.940567986638994 | 0.996152503439573 | 0.900-1.102 | 9.14430979399684 | 11 | 0.608573776114008 | 0.0042848559500448 | 0.544172918415123 | 97.7020940231487 | 40.6224398912473 | 19.8092429981635 | 0.809480219636278 |
| HFrEFmeta | GCST90274835 | SLAMF1 | Weighted_mode | 12 | -0.0163671512880253 | 0.0557036067179947 | 0.768891094999725 | 0.983766062764244 | 0.882-1.097 | 9.14430979399684 | 11 | 0.608573776114008 | 0.0042848559500448 | 0.544172918415123 | 97.7020940231487 | 40.6224398912473 | 19.8092429981635 | 0.809480219636278 |
| HFrEFmeta | GCST90274837 | STAMBP | Egger | 6 | 0.0873710923575404 | 0.143839366742112 | 0.543571369300973 | 1.09130157826172 | 0.823-1.447 | 3.43415726187693 | 5 | 0.633373045495304 | -0.0019605152970535 | 0.891287038192012 | 96.1205468220394 | 22.8694197632609 | 19.8739001223705 | 0.809480219636278 |
| HFrEFmeta | GCST90274837 | STAMBP | IVW_FE | 6 | 0.0698241366035663 | 0.0648642806515604 | 0.281719285692148 | 1.07231958290702 | 0.944-1.218 | 3.43415726187693 | 5 | 0.633373045495304 | -0.0019605152970535 | 0.891287038192012 | 96.1205468220394 | 22.8694197632609 | 19.8739001223705 | 0.809480219636278 |
| HFrEFmeta | GCST90274837 | STAMBP | IVW_RE | 6 | 0.0698241366035663 | 0.0648642806515604 | 0.281719285692148 | 1.07231958290702 | 0.944-1.218 | 3.43415726187693 | 5 | 0.633373045495304 | -0.0019605152970535 | 0.891287038192012 | 96.1205468220394 | 22.8694197632609 | 19.8739001223705 | 0.809480219636278 |
| HFrEFmeta | GCST90274837 | STAMBP | Simple_mode | 6 | 0.137696160792738 | 0.116963404929431 | 0.239092351888643 | 1.14762680327722 | 0.913-1.443 | 3.43415726187693 | 5 | 0.633373045495304 | -0.0019605152970535 | 0.891287038192012 | 96.1205468220394 | 22.8694197632609 | 19.8739001223705 | 0.809480219636278 |
| HFrEFmeta | GCST90274837 | STAMBP | Weighted_median | 6 | 0.0919386549857157 | 0.0822356286123879 | 0.263571032929188 | 1.09629756762803 | 0.933-1.288 | 3.43415726187693 | 5 | 0.633373045495304 | -0.0019605152970535 | 0.891287038192012 | 96.1205468220394 | 22.8694197632609 | 19.8739001223705 | 0.809480219636278 |
| HFrEFmeta | GCST90274837 | STAMBP | Weighted_mode | 6 | 0.11286154537525 | 0.106130706405536 | 0.28759140057922 | 1.11947692546045 | 0.909-1.378 | 3.43415726187693 | 5 | 0.633373045495304 | -0.0019605152970535 | 0.891287038192012 | 96.1205468220394 | 22.8694197632609 | 19.8739001223705 | 0.809480219636278 |

| outcome | gcst | gene | method | n_iv | beta | se | p | OR | OR_95CI | Q | Q_df | Q_p | egger_intercept | egger_intercept_p | I2_GX | mean_F | min_F | FDR |
|---|---|---|---|---|---|---|---|---|---|---|---|---|---|---|---|---|---|---|
| HFrEFmeta | GCST90274836 | SULT1A1 | Egger | 14 | 0.0341783864138426 | 0.0816903721077043 | 0.675662429605346 | 1.03476917902803 | 0.882-1.214 | 17.2281854790097 | 13 | 0.189081641618132 | -0.0062981384493692 | 0.502789235324523 | 97.17714490467 | 45.2071578147715 | 20.4939737034332 | 0.909847050368547 |
| HFrEFmeta | GCST90274836 | SULT1A1 | IVW_FE | 14 | -0.0157672967931044 | 0.0284232639823882 | 0.579077919477752 | 0.984356356286355 | 0.931-1.041 | 17.2281854790097 | 13 | 0.189081641618132 | -0.0062981384493692 | 0.502789235324523 | 97.17714490467 | 45.2071578147715 | 20.4939737034332 | 0.909847050368547 |
| HFrEFmeta | GCST90274836 | SULT1A1 | IVW_RE | 14 | -0.0157672967931044 | 0.0327206589980049 | 0.62989411179361 | 0.984356356286355 | 0.923-1.050 | 17.2281854790097 | 13 | 0.189081641618132 | -0.0062981384493692 | 0.502789235324523 | 97.17714490467 | 45.2071578147715 | 20.4939737034332 | 0.909847050368547 |
| HFrEFmeta | GCST90274836 | SULT1A1 | Simple_mode | 14 | -0.0918306411088006 | 0.0792066064821839 | 0.246300884640605 | 0.912259635743311 | 0.781-1.065 | 17.2281854790097 | 13 | 0.189081641618132 | -0.0062981384493692 | 0.502789235324523 | 97.17714490467 | 45.2071578147715 | 20.4939737034332 | 0.909847050368547 |
| HFrEFmeta | GCST90274836 | SULT1A1 | Weighted_median | 14 | -0.031612572262545 | 0.0404673161706655 | 0.434692068845065 | 0.968881881088932 | 0.895-1.049 | 17.2281854790097 | 13 | 0.189081641618132 | -0.0062981384493692 | 0.502789235324523 | 97.17714490467 | 45.2071578147715 | 20.4939737034332 | 0.909847050368547 |
| HFrEFmeta | GCST90274836 | SULT1A1 | Weighted_mode | 14 | -0.0332040796111211 | 0.0506220858038016 | 0.511875076779215 | 0.967341124842935 | 0.876-1.068 | 17.2281854790097 | 13 | 0.189081641618132 | -0.0062981384493692 | 0.502789235324523 | 97.17714490467 | 45.2071578147715 | 20.4939737034332 | 0.909847050368547 |
| HFrEFmeta | GCST90274838 | TGFA | Egger | 11 | -0.0968671311913011 | 0.209018368503884 | 0.643050183632864 | 0.907676600030041 | 0.603-1.367 | 20.4559931790997 | 10 | 0.0252230890262767 | 0.0136220723174577 | 0.453047306107366 | 95.5615687188723 | 22.8854633205376 | 19.855936 | 0.909847050368547 |
| HFrEFmeta | GCST90274838 | TGFA | IVW_FE | 11 | 0.0502797754242729 | 0.0494523798375308 | 0.309281339070748 | 1.05156525734062 | 0.954-1.159 | 20.4559931790997 | 10 | 0.0252230890262767 | 0.0136220723174577 | 0.453047306107366 | 95.5615687188723 | 22.8854633205376 | 19.855936 | 0.909847050368547 |
| HFrEFmeta | GCST90274838 | TGFA | IVW_RE | 11 | 0.0502797754242729 | 0.070728994069325 | 0.477159055166528 | 1.05156525734062 | 0.915-1.208 | 20.4559931790997 | 10 | 0.0252230890262767 | 0.0136220723174577 | 0.453047306107366 | 95.5615687188723 | 22.8854633205376 | 19.855936 | 0.909847050368547 |
| HFrEFmeta | GCST90274838 | TGFA | Simple_mode | 11 | 0.0019017527816045 | 0.0980857889496868 | 0.984531050465733 | 1.0019035622603 | 0.827-1.214 | 20.4559931790997 | 10 | 0.0252230890262767 | 0.0136220723174577 | 0.453047306107366 | 95.5615687188723 | 22.8854633205376 | 19.855936 | 0.909847050368547 |
| HFrEFmeta | GCST90274838 | TGFA | Weighted_median | 11 | 0.0007277872481404 | 0.067165729841503 | 0.991354536799442 | 1.00072805214954 | 0.877-1.142 | 20.4559931790997 | 10 | 0.0252230890262767 | 0.0136220723174577 | 0.453047306107366 | 95.5615687188723 | 22.8854633205376 | 19.855936 | 0.909847050368547 |
| HFrEFmeta | GCST90274838 | TGFA | Weighted_mode | 11 | -0.000427815688106 | 0.0954730383429488 | 0.996424682863439 | 0.999572275811976 | 0.829-1.205 | 20.4559931790997 | 10 | 0.0252230890262767 | 0.0136220723174577 | 0.453047306107366 | 95.5615687188723 | 22.8854633205376 | 19.855936 | 0.909847050368547 |
| HFrEFmeta | GCST90274818 | TGFB1 | Egger | 16 | -0.167921742940559 | 0.135174555592019 | 0.214141195599284 | 0.84541999217856 | 0.649-1.102 | 13.1828673959481 | 15 | 0.588175694961138 | 0.0135268096379769 | 0.204956271357164 | 95.6276261051544 | 21.6038719167864 | 19.5703697206263 | 0.98128991689426 |
| HFrEFmeta | GCST90274818 | TGFB1 | IVW_FE | 16 | -0.0061095359800453 | 0.0444512008450214 | 0.890680118443477 | 0.993909089285021 | 0.911-1.084 | 13.1828673959481 | 15 | 0.588175694961138 | 0.0135268096379769 | 0.204956271357164 | 95.6276261051544 | 21.6038719167864 | 19.5703697206263 | 0.98128991689426 |
| HFrEFmeta | GCST90274818 | TGFB1 | IVW_RE | 16 | -0.0061095359800453 | 0.0444512008450214 | 0.890680118443477 | 0.993909089285021 | 0.911-1.084 | 13.1828673959481 | 15 | 0.588175694961138 | 0.0135268096379769 | 0.204956271357164 | 95.6276261051544 | 21.6038719167864 | 19.5703697206263 | 0.98128991689426 |
| HFrEFmeta | GCST90274818 | TGFB1 | Simple_mode | 16 | -0.0825455629788353 | 0.103988273207932 | 0.427313710852473 | 0.920769483900531 | 0.751-1.129 | 13.1828673959481 | 15 | 0.588175694961138 | 0.0135268096379769 | 0.204956271357164 | 95.6276261051544 | 21.6038719167864 | 19.5703697206263 | 0.98128991689426 |
| HFrEFmeta | GCST90274818 | TGFB1 | Weighted_median | 16 | -0.0275188177518988 | 0.0608193986314149 | 0.650932033824399 | 0.972856375411299 | 0.864-1.096 | 13.1828673959481 | 15 | 0.588175694961138 | 0.0135268096379769 | 0.204956271357164 | 95.6276261051544 | 21.6038719167864 | 19.5703697206263 | 0.98128991689426 |
| HFrEFmeta | GCST90274818 | TGFB1 | Weighted_mode | 16 | -0.0550831622150793 | 0.0965205835277565 | 0.568210989892838 | 0.946406439424874 | 0.783-1.144 | 13.1828673959481 | 15 | 0.588175694961138 | 0.0135268096379769 | 0.204956271357164 | 95.6276261051544 | 21.6038719167864 | 19.5703697206263 | 0.98128991689426 |
| HFrEFmeta | GCST90274839 | TNF | Egger | 10 | 0.100114775972145 | 0.103070385409455 | 0.331386782708728 | 1.10529777242193 | 0.903-1.353 | 6.20824657671523 | 9 | 0.718908722310043 | -0.0089741431964173 | 0.344639780035969 | 95.5350544071404 | 21.6423557488305 | 19.7894139273356 | 0.95419752608832 |
| HFrEFmeta | GCST90274839 | TNF | IVW_FE | 10 | 0.0133061841609646 | 0.0467518913602691 | 0.775940845390502 | 1.01339510539247 | 0.925-1.111 | 6.20824657671523 | 9 | 0.718908722310043 | -0.0089741431964173 | 0.344639780035969 | 95.5350544071404 | 21.6423557488305 | 19.7894139273356 | 0.95419752608832 |
| HFrEFmeta | GCST90274839 | TNF | IVW_RE | 10 | 0.0133061841609646 | 0.0467518913602691 | 0.775940845390502 | 1.01339510539247 | 0.925-1.111 | 6.20824657671523 | 9 | 0.718908722310043 | -0.0089741431964173 | 0.344639780035969 | 95.5350544071404 | 21.6423557488305 | 19.7894139273356 | 0.95419752608832 |
| HFrEFmeta | GCST90274839 | TNF | Simple_mode | 10 | -0.0811795975037807 | 0.104055272304924 | 0.435297629539336 | 0.922028082631532 | 0.752-1.131 | 6.20824657671523 | 9 | 0.718908722310043 | -0.0089741431964173 | 0.344639780035969 | 95.5350544071404 | 21.6423557488305 | 19.7894139273356 | 0.95419752608832 |
| HFrEFmeta | GCST90274839 | TNF | Weighted_median | 10 | 0.057557524931118 | 0.0625430271056918 | 0.357422883012253 | 1.05924620196699 | 0.937-1.197 | 6.20824657671523 | 9 | 0.718908722310043 | -0.0089741431964173 | 0.344639780035969 | 95.5350544071404 | 21.6423557488305 | 19.7894139273356 | 0.95419752608832 |
| HFrEFmeta | GCST90274839 | TNF | Weighted_mode | 10 | 0.0892320334606491 | 0.0913918146492234 | 0.328882186538671 | 1.09333431704153 | 0.914-1.308 | 6.20824657671523 | 9 | 0.718908722310043 | -0.0089741431964173 | 0.344639780035969 | 95.5350544071404 | 21.6423557488305 | 19.7894139273356 | 0.95419752608832 |
| HFrEFmeta | GCST90274830 | TNFRSF11B | Egger | 7 | -0.107081333165352 | 0.166667391680215 | 0.520558193107953 | 0.898452596025002 | 0.648-1.246 | 10.236076103224 | 6 | 0.115055956613979 | 0.0127149495024645 | 0.414702757209041 | 96.3273885163238 | 43.6596915888625 | 20.3070020829995 | 0.954371917198875 |
| HFrEFmeta | GCST90274830 | TNFRSF11B | IVW_FE | 7 | 0.0175280123979923 | 0.0495616607629576 | 0.723593166839496 | 1.01768252947953 | 0.923-1.122 | 10.236076103224 | 6 | 0.115055956613979 | 0.0127149495024645 | 0.414702757209041 | 96.3273885163238 | 43.6596915888625 | 20.3070020829995 | 0.954371917198875 |
| HFrEFmeta | GCST90274830 | TNFRSF11B | IVW_RE | 7 | 0.0175280123979923 | 0.0647346759884197 | 0.786570261427644 | 1.01768252947953 | 0.896-1.155 | 10.236076103224 | 6 | 0.115055956613979 | 0.0127149495024645 | 0.414702757209041 | 96.3273885163238 | 43.6596915888625 | 20.3070020829995 | 0.954371917198875 |
| HFrEFmeta | GCST90274830 | TNFRSF11B | Simple_mode | 7 | -0.0465951668551116 | 0.0903184946046168 | 0.605925371649649 | 0.95447372198522 | 0.800-1.139 | 10.236076103224 | 6 | 0.115055956613979 | 0.0127149495024645 | 0.414702757209041 | 96.3273885163238 | 43.6596915888625 | 20.3070020829995 | 0.954371917198875 |
| HFrEFmeta | GCST90274830 | TNFRSF11B | Weighted_median | 7 | -0.0583770506903143 | 0.0623253366468383 | 0.348938424389644 | 0.943294210642319 | 0.835-1.066 | 10.236076103224 | 6 | 0.115055956613979 | 0.0127149495024645 | 0.414702757209041 | 96.3273885163238 | 43.6596915888625 | 20.3070020829995 | 0.954371917198875 |
| HFrEFmeta | GCST90274830 | TNFRSF11B | Weighted_mode | 7 | -0.0601605733058287 | 0.0629074927654764 | 0.338903524689315 | 0.941613323480257 | 0.832-1.065 | 10.236076103224 | 6 | 0.115055956613979 | 0.0127149495024645 | 0.414702757209041 | 96.3273885163238 | 43.6596915888625 | 20.3070020829995 | 0.954371917198875 |
| HFrEFmeta | GCST90274841 | TNFRSF9 | Egger | 15 | 0.177507486149287 | 0.130309450609915 | 0.173134890775241 | 1.19423699810545 | 0.925-1.542 | 16.0564703746582 | 14 | 0.309937867677358 | -0.0149737243396955 | 0.216773738252487 | 96.4599820974099 | 29.0490838951711 | 19.9100594530321 | 0.909847050368547 |
| HFrEFmeta | GCST90274841 | TNFRSF9 | IVW_FE | 15 | 0.0232360647926922 | 0.0353377860757912 | 0.510832724273798 | 1.02350812526456 | 0.955-1.097 | 16.0564703746582 | 14 | 0.309937867677358 | -0.0149737243396955 | 0.216773738252487 | 96.4599820974099 | 29.0490838951711 | 19.9100594530321 | 0.909847050368547 |
| HFrEFmeta | GCST90274841 | TNFRSF9 | IVW_RE | 15 | 0.0232360647926922 | 0.0378442898990115 | 0.539221075566178 | 1.02350812526456 | 0.950-1.102 | 16.0564703746582 | 14 | 0.309937867677358 | -0.0149737243396955 | 0.216773738252487 | 96.4599820974099 | 29.0490838951711 | 19.9100594530321 | 0.909847050368547 |
| HFrEFmeta | GCST90274841 | TNFRSF9 | Simple_mode | 15 | 0.0182862591885568 | 0.0849275154974228 | 0.829520898494251 | 1.01845447661755 | 0.862-1.203 | 16.0564703746582 | 14 | 0.309937867677358 | -0.0149737243396955 | 0.216773738252487 | 96.4599820974099 | 29.0490838951711 | 19.9100594530321 | 0.909847050368547 |
| HFrEFmeta | GCST90274841 | TNFRSF9 | Weighted_median | 15 | 0.0347464434993108 | 0.0500714179209926 | 0.487721293288167 | 1.03535715397786 | 0.939-1.142 | 16.0564703746582 | 14 | 0.309937867677358 | -0.0149737243396955 | 0.216773738252487 | 96.4599820974099 | 29.0490838951711 | 19.9100594530321 | 0.909847050368547 |
| HFrEFmeta | GCST90274841 | TNFRSF9 | Weighted_mode | 15 | 0.0592266445107328 | 0.0662090630332393 | 0.371033124733797 | 1.06101568687246 | 0.932-1.208 | 16.0564703746582 | 14 | 0.309937867677358 | -0.0149737243396955 | 0.216773738252487 | 96.4599820974099 | 29.0490838951711 | 19.9100594530321 | 0.909847050368547 |
| HFrEFmeta | GCST90274843 | TNFSF10 | Egger | 13 | -0.0580352658290399 | 0.0649566851046992 | 0.371618581175554 | 0.94361666942587 | 0.831-1.072 | 10.6455467473473 | 12 | 0.559514459131175 | 0.0059478407936792 | 0.389694441568174 | 95.5593363587366 | 39.7156780050726 | 19.6059503477637 | 0.95419752608832 |
| HFrEFmeta | GCST90274843 | TNFSF10 | IVW_FE | 13 | -0.0110114412815719 | 0.0350825533744346 | 0.753618038841118 | 0.989048962722963 | 0.923-1.059 | 10.6455467473473 | 12 | 0.559514459131175 | 0.0059478407936792 | 0.389694441568174 | 95.5593363587366 | 39.7156780050726 | 19.6059503477637 | 0.95419752608832 |
| HFrEFmeta | GCST90274843 | TNFSF10 | IVW_RE | 13 | -0.0110114412815719 | 0.0350825533744346 | 0.753618038841118 | 0.989048962722963 | 0.923-1.059 | 10.6455467473473 | 12 | 0.559514459131175 | 0.0059478407936792 | 0.389694441568174 | 95.5593363587366 | 39.7156780050726 | 19.6059503477637 | 0.95419752608832 |
| HFrEFmeta | GCST90274843 | TNFSF10 | Simple_mode | 13 | -0.0361920184115454 | 0.0758121717760908 | 0.63308400430422 | 0.964455082568777 | 0.831-1.119 | 10.6455467473473 | 12 | 0.559514459131175 | 0.0059478407936792 | 0.389694441568174 | 95.5593363587366 | 39.7156780050726 | 19.6059503477637 | 0.95419752608832 |
| HFrEFmeta | GCST90274843 | TNFSF10 | Weighted_median | 13 | -0.0226408664636632 | 0.0472191515196509 | 0.631593763353114 | 0.97761351453469 | 0.891-1.072 | 10.6455467473473 | 12 | 0.559514459131175 | 0.0059478407936792 | 0.389694441568174 | 95.5593363587366 | 39.7156780050726 | 19.6059503477637 | 0.95419752608832 |
| HFrEFmeta | GCST90274843 | TNFSF10 | Weighted_mode | 13 | -0.0281132278850266 | 0.048973675492426 | 0.565935494066622 | 0.972278271556093 | 0.883-1.070 | 10.6455467473473 | 12 | 0.559514459131175 | 0.0059478407936792 | 0.389694441568174 | 95.5593363587366 | 39.7156780050726 | 19.6059503477637 | 0.95419752608832 |
| HFrEFmeta | GCST90274844 | TNFSF11 | Egger | 16 | 0.0150219933989116 | 0.0853004187894572 | 0.860209950310304 | 1.0151353906478 | 0.859-1.200 | 12.1180473880084 | 15 | 0.670072667925645 | 0.0029569673545072 | 0.730895912368475 | 97.5713076287991 | 40.9599670375742 | 19.6500334150145 | 0.809480219636278 |
| HFrEFmeta | GCST90274844 | TNFSF11 | IVW_FE | 16 | 0.0422746711151199 | 0.0315829847845154 | 0.180724774596884 | 1.04318097108398 | 0.981-1.110 | 12.1180473880084 | 15 | 0.670072667925645 | 0.0029569673545072 | 0.730895912368475 | 97.5713076287991 | 40.9599670375742 | 19.6500334150145 | 0.809480219636278 |
| HFrEFmeta | GCST90274844 | TNFSF11 | IVW_RE | 16 | 0.0422746711151199 | 0.0315829847845154 | 0.180724774596884 | 1.04318097108398 | 0.981-1.110 | 12.1180473880084 | 15 | 0.670072667925645 | 0.0029569673545072 | 0.730895912368475 | 97.5713076287991 | 40.9599670375742 | 19.6500334150145 | 0.809480219636278 |
| HFrEFmeta | GCST90274844 | TNFSF11 | Simple_mode | 16 | -0.0545221567820175 | 0.0826594964664442 | 0.509510919923807 | 0.946937527537005 | 0.805-1.113 | 12.1180473880084 | 15 | 0.670072667925645 | 0.0029569673545072 | 0.730895912368475 | 97.5713076287991 | 40.9599670375742 | 19.6500334150145 | 0.809480219636278 |
| HFrEFmeta | GCST90274844 | TNFSF11 | Weighted_median | 16 | 0.0600275169136659 | 0.0448642272515863 | 0.180902388770094 | 1.06186576541194 | 0.972-1.159 | 12.1180473880084 | 15 | 0.670072667925645 | 0.0029569673545072 | 0.730895912368475 | 97.5713076287991 | 40.9599670375742 | 19.6500334150145 | 0.809480219636278 |
| HFrEFmeta | GCST90274844 | TNFSF11 | Weighted_mode | 16 | 0.0811517372633298 | 0.0597773451436975 | 0.174601193727448 | 1.08453544852306 | 0.965-1.219 | 12.1180473880084 | 15 | 0.670072667925645 | 0.0029569673545072 | 0.730895912368475 | 97.5713076287991 | 40.9599670375742 | 19.6500334150145 | 0.809480219636278 |
| HFrEFmeta | GCST90274846 | TNFSF12 | Egger | 19 | -0.0314049052008409 | 0.14747132907135 | 0.83136127786535 | 0.969083106835572 | 0.726-1.294 | 32.1074356445797 | 18 | 0.0213518929653092 | -0.0058826892822437 | 0.598829140624334 | 96.3190852949601 | 26.1317438692061 | 19.569376615915 | 0.683259257019676 |
| HFrEFmeta | GCST90274846 | TNFSF12 | IVW_FE | 19 | -0.104545416709267 | 0.0360785245486119 | 0.0037588751551391 | 0.900733888108784 | 0.839-0.967 | 32.1074356445797 | 18 | 0.0213518929653092 | -0.0058826892822437 | 0.598829140624334 | 96.3190852949601 | 26.1317438692061 | 19.569376615915 | 0.683259257019676 |
| HFrEFmeta | GCST90274846 | TNFSF12 | IVW_RE | 19 | -0.104545416709267 | 0.0481853842232405 | 0.0300333739349308 | 0.900733888108784 | 0.820-0.990 | 32.1074356445797 | 18 | 0.0213518929653092 | -0.0058826892822437 | 0.598829140624334 | 96.3190852949601 | 26.1317438692061 | 19.569376615915 | 0.683259257019676 |
| HFrEFmeta | GCST90274846 | TNFSF12 | Simple_mode | 19 | -0.121366772524474 | 0.109187515714898 | 0.266334086214363 | 0.885709046269028 | 0.715-1.097 | 32.1074356445797 | 18 | 0.0213518929653092 | -0.0058826892822437 | 0.598829140624334 | 96.3190852949601 | 26.1317438692061 | 19.569376615915 | 0.683259257019676 |
| HFrEFmeta | GCST90274846 | TNFSF12 | Weighted_median | 19 | -0.112796731513171 | 0.0552026799279666 | 0.0410207861400109 | 0.893332227952092 | 0.802-0.995 | 32.1074356445797 | 18 | 0.0213518929653092 | -0.0058826892822437 | 0.598829140624334 | 96.3190852949601 | 26.1317438692061 | 19.569376615915 | 0.683259257019676 |
| HFrEFmeta | GCST90274846 | TNFSF12 | Weighted_mode | 19 | 0.0640093325458006 | 0.0906616331941483 | 0.480172913197703 | 1.06610234816407 | 0.893-1.273 | 32.1074356445797 | 18 | 0.0213518929653092 | -0.0058826892822437 | 0.598829140624334 | 96.3190852949601 | 26.1317438692061 | 19.569376615915 | 0.683259257019676 |
| HFrEFmeta | GCST90274842 | TNFSF14 | Egger | 12 | 0.0148274757140339 | 0.0453470235159122 | 0.743684580621144 | 1.01493794806543 | 0.929-1.109 | 10.0070098155294 | 11 | 0.529756722017784 | 0.0041781497432766 | 0.51697240146329 | 97.4551625307807 | 46.8295750591978 | 20.0490086879038 | 0.809480219636278 |
| HFrEFmeta | GCST90274842 | TNFSF14 | IVW_FE | 12 | 0.0367053965018363 | 0.0302742971310346 | 0.225348702115187 | 1.0373873578711 | 0.978-1.101 | 10.0070098155294 | 11 | 0.529756722017784 | 0.0041781497432766 | 0.51697240146329 | 97.4551625307807 | 46.8295750591978 | 20.0490086879038 | 0.809480219636278 |
| HFrEFmeta | GCST90274842 | TNFSF14 | IVW_RE | 12 | 0.0367053965018363 | 0.0302742971310346 | 0.225348702115187 | 1.0373873578711 | 0.978-1.101 | 10.0070098155294 | 11 | 0.529756722017784 | 0.0041781497432766 | 0.51697240146329 | 97.4551625307807 | 46.8295750591978 | 20.0490086879038 | 0.809480219636278 |
| HFrEFmeta | GCST90274842 | TNFSF14 | Simple_mode | 12 | 0.0545665801714591 | 0.0764917154642542 | 0.475619378660678 | 1.05608278824613 | 0.909-1.227 | 10.0070098155294 | 11 | 0.529756722017784 | 0.0041781497432766 | 0.51697240146329 | 97.4551625307807 | 46.8295750591978 | 20.0490086879038 | 0.809480219636278 |
| HFrEFmeta | GCST90274842 | TNFSF14 | Weighted_median | 12 | 0.0469540709162698 | 0.0392289596747265 | 0.231336302042516 | 1.04807387090162 | 0.971-1.132 | 10.0070098155294 | 11 | 0.529756722017784 | 0.0041781497432766 | 0.51697240146329 | 97.4551625307807 | 46.8295750591978 | 20.0490086879038 | 0.809480219636278 |
| HFrEFmeta | GCST90274842 | TNFSF14 | Weighted_mode | 12 | 0.0467878357992662 | 0.0432662681529113 | 0.279522372311065 | 1.04789965869956 | 0.963-1.141 | 10.0070098155294 | 11 | 0.529756722017784 | 0.0041781497432766 | 0.51697240146329 | 97.4551625307807 | 46.8295750591978 | 20.0490086879038 | 0.809480219636278 |
| HFrEFmeta | GCST90274845 | TSLP | Egger | 9 | 0.216998041483264 | 0.18139752621595 | 0.231596324343605 | 1.24234166898843 | 0.871-1.773 | 10.0708688182765 | 8 | 0.260087057052552 | -0.0236216073455173 | 0.146235676149357 | 95.4654701259496 | 21.3295769216708 | 19.6714585166399 | 0.909847050368547 |
| HFrEFmeta | GCST90274845 | TSLP | IVW_FE | 9 | -0.0342861678050339 | 0.0520490062657148 | 0.5100700791171 | 0.966294942565084 | 0.873-1.070 | 10.0708688182765 | 8 | 0.260087057052552 | -0.0236216073455173 | 0.146235676149357 | 95.4654701259496 | 21.3295769216708 | 19.6714585166399 | 0.909847050368547 |
| HFrEFmeta | GCST90274845 | TSLP | IVW_RE | 9 | -0.0342861678050339 | 0.0583983959336447 | 0.557131147818522 | 0.966294942565084 | 0.862-1.083 | 10.0708688182765 | 8 | 0.260087057052552 | -0.0236216073455173 | 0.146235676149357 | 95.4654701259496 | 21.3295769216708 | 19.6714585166399 | 0.909847050368547 |
| HFrEFmeta | GCST90274845 | TSLP | Simple_mode | 9 | 0.0619300655512418 | 0.139868655958815 | 0.657929928652297 | 1.06388793970972 | 0.809-1.399 | 10.0708688182765 | 8 | 0.260087057052552 | -0.0236216073455173 | 0.146235676149357 | 95.4654701259496 | 21.3295769216708 | 19.6714585166399 | 0.909847050368547 |
| HFrEFmeta | GCST90274845 | TSLP | Weighted_median | 9 | 0.0112169129545922 | 0.075123611300238 | 0.881306855410942 | 1.01128005840084 | 0.873-1.172 | 10.0708688182765 | 8 | 0.260087057052552 | -0.0236216073455173 | 0.146235676149357 | 95.4654701259496 | 21.3295769216708 | 19.6714585166399 | 0.909847050368547 |
| HFrEFmeta | GCST90274845 | TSLP | Weighted_mode | 9 | 0.0749447823274673 | 0.14063358880151 | 0.594097179548793 | 1.07782463427376 | 0.818-1.420 | 10.0708688182765 | 8 | 0.260087057052552 | -0.0236216073455173 | 0.146235676149357 | 95.4654701259496 | 21.3295769216708 | 19.6714585166399 | 0.909847050368547 |
| HFrEFmeta | GCST90274848 | VEGFA | Egger | 16 | -0.150020371539072 | 0.11119762402841 | 0.177294286618378 | 0.860690442657482 | 0.692-1.070 | 13.0298280741448 | 15 | 0.599993938466207 | 0.0111375611523428 | 0.263292621521187 | 96.3681676777278 | 25.8485656740253 | 19.634066587396 | 0.835495115437874 |
| HFrEFmeta | GCST90274848 | VEGFA | IVW_FE | 16 | -0.0338732627259292 | 0.0398061776706972 | 0.394794395206908 | 0.966694013038225 | 0.894-1.045 | 13.0298280741448 | 15 | 0.599993938466207 | 0.0111375611523428 | 0.263292621521187 | 96.3681676777278 | 25.8485656740253 | 19.634066587396 | 0.835495115437874 |
| HFrEFmeta | GCST90274848 | VEGFA | IVW_RE | 16 | -0.0338732627259292 | 0.0398061776706972 | 0.394794395206908 | 0.966694013038225 | 0.894-1.045 | 13.0298280741448 | 15 | 0.599993938466207 | 0.0111375611523428 | 0.263292621521187 | 96.3681676777278 | 25.8485656740253 | 19.634066587396 | 0.835495115437874 |
| HFrEFmeta | GCST90274848 | VEGFA | Simple_mode | 16 | -0.165013123307459 | 0.100172191658976 | 0.099497480809984 | 0.847882576991156 | 0.697-1.032 | 13.0298280741448 | 15 | 0.599993938466207 | 0.0111375611523428 | 0.263292621521187 | 96.3681676777278 | 25.8485656740253 | 19.634066587396 | 0.835495115437874 |
| HFrEFmeta | GCST90274848 | VEGFA | Weighted_median | 16 | -0.0171920391934244 | 0.0554621207943492 | 0.756577660131467 | 0.982954900642235 | 0.882-1.096 | 13.0298280741448 | 15 | 0.599993938466207 | 0.0111375611523428 | 0.263292621521187 | 96.3681676777278 | 25.8485656740253 | 19.634066587396 | 0.835495115437874 |
| HFrEFmeta | GCST90274848 | VEGFA | Weighted_mode | 16 | -0.0066309037664556 | 0.0738079412415427 | 0.928414379321568 | 0.99339103216413 | 0.860-1.148 | 13.0298280741448 | 15 | 0.599993938466207 | 0.0111375611523428 | 0.263292621521187 | 96.3681676777278 | 25.8485656740253 | 19.634066587396 | 0.835495115437874 |

| outcome | gcst | gene | trait | method | n_iv | beta | se | p | OR | OR_95CI | mean_F | min_F | FDR | method_note |
|---|---|---|---|---|---|---|---|---|---|---|---|---|---|---|

| exposure_gcst | exposure | outcome_gcst | outcome | method | n_iv | beta | se | p | beta_units | OR | OR_95CI | Q | Q_df | Q_p | egger_intercept | egger_intercept_p | I2_GX | mean_F | min_F | FDR |
|---|---|---|---|---|---|---|---|---|---|---|---|---|---|---|---|---|---|---|---|---|

| exposure_gcst | exposure | outcome_gcst | outcome | method | n_iv | beta | se | p | beta_units | OR | OR_95CI | Q | Q_df | Q_p | egger_intercept | egger_intercept_p | I2_GX | mean_F | min_F | FDR |
|---|---|---|---|---|---|---|---|---|---|---|---|---|---|---|---|---|---|---|---|---|
| GCST90654629 | HFpEF trans-ethnic meta-analysis | GCST90274759 | ADA | IVW_RE | 29 | -0.0007642895151687 | 0.0494982349953734 | 0.987680559248134 | Protein SD per 1 log-OR HFpEF | 0.999236002479669 | 0.907-1.101 | 28.9674227376601 | 28 | 0.414181717723302 | | | 95.8344101881447 | 24.4950229488922 | 19.4503616042078 | 0.996406871773266 |
| GCST90654629 | HFpEF trans-ethnic meta-analysis | GCST90274760 | ARTN | IVW_RE | 29 | 0.04363103226617 | 0.0552062205179888 | 0.429336128501632 | Protein SD per 1 log-OR HFpEF | 1.0445968612388 | 0.937-1.164 | 19.3096921606792 | 28 | 0.888308848955768 | | | 95.8344101881447 | 24.4950229488922 | 19.4503616042078 | 0.994063341366919 |
| GCST90654629 | HFpEF trans-ethnic meta-analysis | GCST90274761 | AXIN1 | IVW_RE | 29 | -0.0300137738606457 | 0.064785835452486 | 0.643165980485073 | Protein SD per 1 log-OR HFpEF | 0.97043216685902 | 0.855-1.102 | 38.1505456789595 | 28 | 0.0955843256527658 | | | 95.8344101881447 | 24.4950229488922 | 19.4503616042078 | 0.994063341366919 |
| GCST90654629 | HFpEF trans-ethnic meta-analysis | GCST90274763 | CASP8 | IVW_RE | 29 | -0.005327854449634 | 0.0490807471178665 | 0.913557168482422 | Protein SD per 1 log-OR HFpEF | 0.994686313394313 | 0.903-1.095 | 26.9362355653794 | 28 | 0.521721466116454 | | | 95.8344101881447 | 24.4950229488922 | 19.4503616042078 | 0.994063341366919 |
| GCST90654629 | HFpEF trans-ethnic meta-analysis | GCST90274764 | CCL11 | IVW_RE | 29 | -0.0352747644916955 | 0.048476771182802 | 0.466819756710972 | Protein SD per 1 log-OR HFpEF | 0.965340138622296 | 0.878-1.062 | 23.6017471347884 | 28 | 0.702371546138577 | | | 95.8344101881447 | 24.4950229488922 | 19.4503616042078 | 0.994063341366919 |
| GCST90654629 | HFpEF trans-ethnic meta-analysis | GCST90274824 | CCL13 | IVW_RE | 29 | 0.0491702731917503 | 0.0604543164680064 | 0.416019741521681 | Protein SD per 1 log-OR HFpEF | 1.05039919033655 | 0.933-1.183 | 42.7796347492344 | 28 | 0.0365497723648696 | | | 95.8344101881447 | 24.4950229488922 | 19.4503616042078 | 0.994063341366919 |
| GCST90654629 | HFpEF trans-ethnic meta-analysis | GCST90274765 | CCL19 | IVW_RE | 29 | 0.0257071982464724 | 0.0494038790763004 | 0.602821207381736 | Protein SD per 1 log-OR HFpEF | 1.02604047803529 | 0.931-1.130 | 23.2848482664479 | 28 | 0.718656201491177 | | | 95.8344101881447 | 24.4950229488922 | 19.4503616042078 | 0.994063341366919 |
| GCST90654629 | HFpEF trans-ethnic meta-analysis | GCST90274821 | CCL2 | IVW_RE | 29 | -0.0644668965586272 | 0.0487970520374538 | 0.186460431887385 | Protein SD per 1 log-OR HFpEF | 0.937567150447543 | 0.852-1.032 | 24.5074561692115 | 28 | 0.654490334344688 | | | 95.8344101881447 | 24.4950229488922 | 19.4503616042078 | 0.994063341366919 |
| GCST90654629 | HFpEF trans-ethnic meta-analysis | GCST90274766 | CCL20 | IVW_RE | 29 | -0.0533402170008227 | 0.049123137290029 | 0.277546636813445 | Protein SD per 1 log-OR HFpEF | 0.948057412358946 | 0.861-1.044 | 25.018464602101 | 28 | 0.626830130087254 | | | 95.8344101881447 | 24.4950229488922 | 19.4503616042078 | 0.994063341366919 |
| GCST90654629 | HFpEF trans-ethnic meta-analysis | GCST90274767 | CCL23 | IVW_RE | 29 | 0.0406180141867451 | 0.057769070223075 | 0.481987165921568 | Protein SD per 1 log-OR HFpEF | 1.04145420882194 | 0.930-1.166 | 39.3324696101687 | 28 | 0.0757217058831308 | | | 95.8344101881447 | 24.4950229488922 | 19.4503616042078 | 0.994063341366919 |
| GCST90654629 | HFpEF trans-ethnic meta-analysis | GCST90274768 | CCL25 | IVW_RE | 29 | -0.0218382592587955 | 0.0485208367092272 | 0.65265274135961 | Protein SD per 1 log-OR HFpEF | 0.978398469148008 | 0.890-1.076 | 20.9964920037158 | 28 | 0.825495271117326 | | | 95.8344101881447 | 24.4950229488922 | 19.4503616042078 | 0.994063341366919 |
| GCST90654629 | HFpEF trans-ethnic meta-analysis | GCST90274769 | CCL28 | IVW_RE | 29 | 0.0144120354989111 | 0.0472517711235019 | 0.760362198379395 | Protein SD per 1 log-OR HFpEF | 1.01451638959819 | 0.925-1.113 | 24.8535884798613 | 28 | 0.635792283102809 | | | 95.8344101881447 | 24.4950229488922 | 19.4503616042078 | 0.994063341366919 |
| GCST90654629 | HFpEF trans-ethnic meta-analysis | GCST90274825 | CCL3 | IVW_RE | 29 | 0.0324369022703772 | 0.0506593299843615 | 0.521981002971256 | Protein SD per 1 log-OR HFpEF | 1.03296871310707 | 0.935-1.141 | 30.2156008982221 | 28 | 0.352986237910031 | | | 95.8344101881447 | 24.4950229488922 | 19.4503616042078 | 0.994063341366919 |
| GCST90654629 | HFpEF trans-ethnic meta-analysis | GCST90274770 | CCL4 | IVW_RE | 29 | -0.0168720361798129 | 0.0492982596600006 | 0.732167235363622 | Protein SD per 1 log-OR HFpEF | 0.983269499506292 | 0.893-1.083 | 27.6090367596325 | 28 | 0.485302916565084 | | | 95.8344101881447 | 24.4950229488922 | 19.4503616042078 | 0.994063341366919 |
| GCST90654629 | HFpEF trans-ethnic meta-analysis | GCST90274823 | CCL7 | IVW_RE | 29 | -0.0347558964349739 | 0.0554201351160115 | 0.530570864584507 | Protein SD per 1 log-OR HFpEF | 0.965841152752972 | 0.866-1.077 | 21.4535034977353 | 28 | 0.805941279657047 | | | 95.8344101881447 | 24.4950229488922 | 19.4503616042078 | 0.994063341366919 |
| GCST90654629 | HFpEF trans-ethnic meta-analysis | GCST90274822 | CCL8 | IVW_RE | 29 | -0.0133065946034409 | 0.0492975554220903 | 0.787218703363123 | Protein SD per 1 log-OR HFpEF | 0.986781546739685 | 0.896-1.087 | 26.9651130005681 | 28 | 0.520147487623531 | | | 95.8344101881447 | 24.4950229488922 | 19.4503616042078 | 0.994063341366919 |
| GCST90654629 | HFpEF trans-ethnic meta-analysis | GCST90274771 | CD244 | IVW_RE | 29 | -0.0065698047045055 | 0.0545804309508187 | 0.904190661309216 | Protein SD per 1 log-OR HFpEF | 0.993451729278594 | 0.893-1.106 | 35.1270337357407 | 28 | 0.166199616890955 | | | 95.8344101881447 | 24.4950229488922 | 19.4503616042078 | 0.994063341366919 |
| GCST90654629 | HFpEF trans-ethnic meta-analysis | GCST90274832 | CD274 | IVW_RE | 29 | 0.0364047148824685 | 0.0552963632266862 | 0.510309141682458 | Protein SD per 1 log-OR HFpEF | 1.03707548145053 | 0.931-1.156 | 36.5064256642579 | 28 | 0.130150270805303 | | | 95.8344101881447 | 24.4950229488922 | 19.4503616042078 | 0.994063341366919 |
| GCST90654629 | HFpEF trans-ethnic meta-analysis | GCST90274772 | CD40LG | IVW_RE | 29 | -0.0292969466621564 | 0.0596236287146637 | 0.623168523781315 | Protein SD per 1 log-OR HFpEF | 0.971128048414129 | 0.864-1.092 | 43.396641800501 | 28 | 0.0318509114899581 | | | 95.8344101881447 | 24.4950229488922 | 19.4503616042078 | 0.994063341366919 |
| GCST90654629 | HFpEF trans-ethnic meta-analysis | GCST90274773 | CD5 | IVW_RE | 29 | -0.0134159512880034 | 0.0498406386517702 | 0.787793514171295 | Protein SD per 1 log-OR HFpEF | 0.986673641481535 | 0.895-1.088 | 29.6056528595065 | 28 | 0.382311717059865 | | | 95.8344101881447 | 24.4950229488922 | 19.4503616042078 | 0.994063341366919 |
| GCST90654629 | HFpEF trans-ethnic meta-analysis | GCST90274774 | CD6 | IVW_RE | 29 | -0.0135233362356392 | 0.0488145804347006 | 0.781753405285495 | Protein SD per 1 log-OR HFpEF | 0.986567693272934 | 0.897-1.086 | 27.8703565227628 | 28 | 0.471333574757043 | | | 95.8344101881447 | 24.4950229488922 | 19.4503616042078 | 0.994063341366919 |
| GCST90654629 | HFpEF trans-ethnic meta-analysis | GCST90274775 | CDCP1 | IVW_RE | 29 | -0.0060664035227651 | 0.0473087640910384 | 0.897966947708955 | Protein SD per 1 log-OR HFpEF | 0.993951959950907 | 0.906-1.091 | 19.2900932232255 | 28 | 0.888946858852608 | | | 95.8344101881447 | 24.4950229488922 | 19.4503616042078 | 0.994063341366919 |
| GCST90654629 | HFpEF trans-ethnic meta-analysis | GCST90274776 | CSF1 | IVW_RE | 29 | 0.0135866095754081 | 0.0483589877933841 | 0.778746339859825 | Protein SD per 1 log-OR HFpEF | 1.01367932698451 | 0.922-1.114 | 28.3493130865772 | 28 | 0.446057003219747 | | | 95.8344101881447 | 24.4950229488922 | 19.4503616042078 | 0.994063341366919 |
| GCST90654629 | HFpEF trans-ethnic meta-analysis | GCST90274777 | CST5 | IVW_RE | 29 | -0.0383210918195376 | 0.0520738960957368 | 0.461792589486153 | Protein SD per 1 log-OR HFpEF | 0.962403871263836 | 0.869-1.066 | 32.6910576961631 | 28 | 0.247306923146247 | | | 95.8344101881447 | 24.4950229488922 | 19.4503616042078 | 0.994063341366919 |
| GCST90654629 | HFpEF trans-ethnic meta-analysis | GCST90274778 | CX3CL1 | IVW_RE | 29 | -0.025774547204692 | 0.0600064242812226 | 0.667537714641273 | Protein SD per 1 log-OR HFpEF | 0.97455478094235 | 0.866-1.096 | 43.0351705162351 | 28 | 0.034533803604627 | | | 95.8344101881447 | 24.4950229488922 | 19.4503616042078 | 0.994063341366919 |
| GCST90654629 | HFpEF trans-ethnic meta-analysis | GCST90274779 | CXCL1 | IVW_RE | 29 | -0.0061228065380202 | 0.0491350085972133 | 0.900830810861322 | Protein SD per 1 log-OR HFpEF | 0.993895899644347 | 0.903-1.094 | 22.6975175346811 | 28 | 0.748024641615129 | | | 95.8344101881447 | 24.4950229488922 | 19.4503616042078 | 0.994063341366919 |
| GCST90654629 | HFpEF trans-ethnic meta-analysis | GCST90274780 | CXCL10 | IVW_RE | 29 | -0.0270110200732721 | 0.0488752200563835 | 0.580501279597739 | Protein SD per 1 log-OR HFpEF | 0.973350515071238 | 0.884-1.071 | 21.2702986968611 | 28 | 0.813900440210128 | | | 95.8344101881447 | 24.4950229488922 | 19.4503616042078 | 0.994063341366919 |
| GCST90654629 | HFpEF trans-ethnic meta-analysis | GCST90274781 | CXCL11 | IVW_RE | 29 | 0.0326988166050661 | 0.0496872898733594 | 0.510478904439994 | Protein SD per 1 log-OR HFpEF | 1.03323929785378 | 0.937-1.139 | 28.7307184531507 | 28 | 0.426279622410075 | | | 95.8344101881447 | 24.4950229488922 | 19.4503616042078 | 0.994063341366919 |
| GCST90654629 | HFpEF trans-ethnic meta-analysis | GCST90274782 | CXCL5 | IVW_RE | 29 | 0.0002620613575427 | 0.0581927477211156 | 0.996406871773266 | Protein SD per 1 log-OR HFpEF | 1.00026209569862 | 0.892-1.121 | 39.0713137008407 | 28 | 0.079782704596872 | | | 95.8344101881447 | 24.4950229488922 | 19.4503616042078 | 0.996406871773266 |
| GCST90654629 | HFpEF trans-ethnic meta-analysis | GCST90274783 | CXCL6 | IVW_RE | 29 | 0.0039607246701889 | 0.0521366812102447 | 0.939444476456648 | Protein SD per 1 log-OR HFpEF | 1.00396857870595 | 0.906-1.112 | 31.3977540187434 | 28 | 0.299704422131649 | | | 95.8344101881447 | 24.4950229488922 | 19.4503616042078 | 0.994063341366919 |
| GCST90654629 | HFpEF trans-ethnic meta-analysis | GCST90274817 | CXCL8 | IVW_RE | 29 | 0.0224131801818703 | 0.0488494651803591 | 0.646362423240535 | Protein SD per 1 log-OR HFpEF | 1.02266624261288 | 0.929-1.125 | 24.7761353039904 | 28 | 0.63999095716425 | | | 95.8344101881447 | 24.4950229488922 | 19.4503616042078 | 0.994063341366919 |
| GCST90654629 | HFpEF trans-ethnic meta-analysis | GCST90274784 | CXCL9 | IVW_RE | 29 | -0.0542749949219661 | 0.0473390852737841 | 0.251581918426839 | Protein SD per 1 log-OR HFpEF | 0.947171603303773 | 0.863-1.039 | 23.1192613150397 | 28 | 0.727048816846283 | | | 95.8344101881447 | 24.4950229488922 | 19.4503616042078 | 0.994063341366919 |
| GCST90654629 | HFpEF trans-ethnic meta-analysis | GCST90274785 | DNER | IVW_RE | 29 | -0.009065149506398 | 0.0485754611119833 | 0.851958633674348 | Protein SD per 1 log-OR HFpEF | 0.990975815084555 | 0.901-1.090 | 28.9941719228296 | 28 | 0.412823578657868 | | | 95.8344101881447 | 24.4950229488922 | 19.4503616042078 | 0.994063341366919 |
| GCST90654629 | HFpEF trans-ethnic meta-analysis | GCST90274758 | EIF4EBP1 | IVW_RE | 29 | -0.001899995961908 | 0.0549673097521531 | 0.972425872358249 | Protein SD per 1 log-OR HFpEF | 0.998101807887803 | 0.896-1.112 | 34.8666729311506 | 28 | 0.173781715335022 | | | 95.8344101881447 | 24.4950229488922 | 19.4503616042078 | 0.996406871773266 |
| GCST90654629 | HFpEF trans-ethnic meta-analysis | GCST90274787 | FGF19 | IVW_RE | 29 | 0.0049819092039075 | 0.0493100691522893 | 0.919524827641683 | Protein SD per 1 log-OR HFpEF | 1.00499433954727 | 0.912-1.107 | 28.0022128674915 | 28 | 0.464330299562348 | | | 95.8344101881447 | 24.4950229488922 | 19.4503616042078 | 0.994063341366919 |
| GCST90654629 | HFpEF trans-ethnic meta-analysis | GCST90274788 | FGF21 | IVW_RE | 29 | 0.039289701197853 | 0.0493536804147375 | 0.425982908508707 | Protein SD per 1 log-OR HFpEF | 1.04007175004127 | 0.944-1.146 | 25.1770634717131 | 28 | 0.618181729759588 | | | 95.8344101881447 | 24.4950229488922 | 19.4503616042078 | 0.994063341366919 |
| GCST90654629 | HFpEF trans-ethnic meta-analysis | GCST90274789 | FGF23 | IVW_RE | 29 | 0.0018389121605768 | 0.0497636556300311 | 0.97052254807782 | Protein SD per 1 log-OR HFpEF | 1.00184060399643 | 0.909-1.104 | 30.0259721004482 | 28 | 0.361977363709651 | | | 95.8344101881447 | 24.4950229488922 | 19.4503616042078 | 0.996406871773266 |
| GCST90654629 | HFpEF trans-ethnic meta-analysis | GCST90274790 | FGF5 | IVW_RE | 29 | 0.132895121825498 | 0.133019745539975 | 0.317764115954311 | Protein SD per 1 log-OR HFpEF | 1.14213020751808 | 0.880-1.482 | 171.94727119122 | 28 | 1.21553030715656E-22 | | | 95.8344101881447 | 24.4950229488922 | 19.4503616042078 | 0.994063341366919 |
| GCST90654629 | HFpEF trans-ethnic meta-analysis | GCST90274791 | FLT3LG | IVW_RE | 29 | 0.0265866434164347 | 0.0487795312012088 | 0.585728154076737 | Protein SD per 1 log-OR HFpEF | 1.0269432212763 | 0.933-1.130 | 27.0725039102014 | 28 | 0.514301412182251 | | | 95.8344101881447 | 24.4950229488922 | 19.4503616042078 | 0.994063341366919 |
| GCST90654629 | HFpEF trans-ethnic meta-analysis | GCST90274792 | GDNF | IVW_RE | 29 | 0.026437171827754 | 0.0483894725755703 | 0.584831288350134 | Protein SD per 1 log-OR HFpEF | 1.02678973391281 | 0.934-1.129 | 20.4927554067789 | 28 | 0.845845660292162 | | | 95.8344101881447 | 24.4950229488922 | 19.4503616042078 | 0.994063341366919 |
| GCST90654629 | HFpEF trans-ethnic meta-analysis | GCST90274793 | HGF | IVW_RE | 29 | 0.0213688591243727 | 0.0506826960378594 | 0.673302105771739 | Protein SD per 1 log-OR HFpEF | 1.02159880819006 | 0.925-1.128 | 30.9990354296034 | 28 | 0.317123359785163 | | | 95.8344101881447 | 24.4950229488922 | 19.4503616042078 | 0.994063341366919 |
| GCST90654629 | HFpEF trans-ethnic meta-analysis | GCST90274794 | IFNG | IVW_RE | 29 | -0.0165001004703592 | 0.0546266146388659 | 0.762612112089409 | Protein SD per 1 log-OR HFpEF | 0.983635280564478 | 0.884-1.095 | 16.0626864553675 | 28 | 0.964881901022287 | | | 95.8344101881447 | 24.4950229488922 | 19.4503616042078 | 0.994063341366919 |
| GCST90654629 | HFpEF trans-ethnic meta-analysis | GCST90274795 | IL10 | IVW_RE | 29 | -0.122746236632472 | 0.0491724659001591 | 0.0125517931562211 | Protein SD per 1 log-OR HFpEF | 0.884488084759477 | 0.803-0.974 | 26.1021490587515 | 28 | 0.567429624492499 | | | 95.8344101881447 | 24.4950229488922 | 19.4503616042078 | 0.994063341366919 |
| GCST90654629 | HFpEF trans-ethnic meta-analysis | GCST90274796 | IL10RA | IVW_RE | 29 | 0.0816392407742315 | 0.0552639732562296 | 0.139606035168519 | Protein SD per 1 log-OR HFpEF | 1.08506429225802 | 0.974-1.209 | 24.0621029585451 | 28 | 0.678253318205391 | | | 95.8344101881447 | 24.4950229488922 | 19.4503616042078 | 0.994063341366919 |
| GCST90654629 | HFpEF trans-ethnic meta-analysis | GCST90274797 | IL10RB | IVW_RE | 29 | 0.005311707482206 | 0.0480843880627998 | 0.912039524748984 | Protein SD per 1 log-OR HFpEF | 1.00532583961123 | 0.915-1.105 | 26.7701460812647 | 28 | 0.530788878828656 | | | 95.8344101881447 | 24.4950229488922 | 19.4503616042078 | 0.994063341366919 |
| GCST90654629 | HFpEF trans-ethnic meta-analysis | GCST90274798 | IL12B | IVW_RE | 29 | -0.0052468655788082 | 0.0661500322734774 | 0.936779962191596 | Protein SD per 1 log-OR HFpEF | 0.994766875177921 | 0.874-1.132 | 51.1768630303256 | 28 | 0.0047656997357155 | | | 95.8344101881447 | 24.4950229488922 | 19.4503616042078 | 0.994063341366919 |
| GCST90654629 | HFpEF trans-ethnic meta-analysis | GCST90274799 | IL13 | IVW_RE | 29 | 0.0760207079126876 | 0.0559675457867689 | 0.174368564293995 | Protein SD per 1 log-OR HFpEF | 1.0789849174514 | 0.967-1.204 | 28.781684978556 | 28 | 0.423662861427811 | | | 95.8344101881447 | 24.4950229488922 | 19.4503616042078 | 0.994063341366919 |
| GCST90654629 | HFpEF trans-ethnic meta-analysis | GCST90274800 | IL15RA | IVW_RE | 29 | -0.0803829211770399 | 0.0539992942101668 | 0.136594820930477 | Protein SD per 1 log-OR HFpEF | 0.922762933257737 | 0.830-1.026 | 24.4573690353968 | 28 | 0.657180886418997 | | | 95.8344101881447 | 24.4950229488922 | 19.4503616042078 | 0.994063341366919 |
| GCST90654629 | HFpEF trans-ethnic meta-analysis | GCST90274801 | IL17A | IVW_RE | 29 | 0.0202317855767163 | 0.0602885683587902 | 0.73718575890544 | Protein SD per 1 log-OR HFpEF | 1.02043783538977 | 0.907-1.148 | 33.4401403192253 | 28 | 0.219915529161251 | | | 95.8344101881447 | 24.4950229488922 | 19.4503616042078 | 0.994063341366919 |
| GCST90654629 | HFpEF trans-ethnic meta-analysis | GCST90274802 | IL17C | IVW_RE | 29 | -0.0515230204570035 | 0.0550679300715592 | 0.349465471479315 | Protein SD per 1 log-OR HFpEF | 0.949781785299782 | 0.853-1.058 | 25.1198824814476 | 28 | 0.621302629034513 | | | 95.8344101881447 | 24.4950229488922 | 19.4503616042078 | 0.994063341366919 |
| GCST90654629 | HFpEF trans-ethnic meta-analysis | GCST90274803 | IL18 | IVW_RE | 29 | -0.0177241568819014 | 0.0490034032102448 | 0.717581931929788 | Protein SD per 1 log-OR HFpEF | 0.982431992089412 | 0.892-1.081 | 24.1066562134503 | 28 | 0.675893476455881 | | | 95.8344101881447 | 24.4950229488922 | 19.4503616042078 | 0.994063341366919 |
| GCST90654629 | HFpEF trans-ethnic meta-analysis | GCST90274804 | IL18R1 | IVW_RE | 29 | 0.0701402695053673 | 0.0535425071019727 | 0.190198456391581 | Protein SD per 1 log-OR HFpEF | 1.07265863199788 | 0.966-1.191 | 33.5217916042253 | 28 | 0.21706229625802 | | | 95.8344101881447 | 24.4950229488922 | 19.4503616042078 | 0.994063341366919 |
| GCST90654629 | HFpEF trans-ethnic meta-analysis | GCST90274805 | IL1A | IVW_RE | 29 | 0.0888478301963436 | 0.0551951161734526 | 0.107462368996429 | Protein SD per 1 log-OR HFpEF | 1.09291433511233 | 0.981-1.218 | 24.6230632246553 | 28 | 0.648264774814708 | | | 95.8344101881447 | 24.4950229488922 | 19.4503616042078 | 0.994063341366919 |
| GCST90654629 | HFpEF trans-ethnic meta-analysis | GCST90274806 | IL2 | IVW_RE | 29 | 0.0137961430702704 | 0.0549957573396214 | 0.801923653106542 | Protein SD per 1 log-OR HFpEF | 1.01389174901055 | 0.910-1.129 | 27.0240212675705 | 28 | 0.516939210313683 | | | 95.8344101881447 | 24.4950229488922 | 19.4503616042078 | 0.994063341366919 |
| GCST90654629 | HFpEF trans-ethnic meta-analysis | GCST90274807 | IL20 | IVW_RE | 29 | -0.0512059280146841 | 0.0546796699455393 | 0.349030710486651 | Protein SD per 1 log-OR HFpEF | 0.950083001679948 | 0.854-1.058 | 20.9010059034436 | 28 | 0.829451938790939 | | | 95.8344101881447 | 24.4950229488922 | 19.4503616042078 | 0.994063341366919 |
| GCST90654629 | HFpEF trans-ethnic meta-analysis | GCST90274808 | IL20RA | IVW_RE | 29 | -0.0647228066164931 | 0.0611658938430466 | 0.289986197430943 | Protein SD per 1 log-OR HFpEF | 0.937327248281816 | 0.831-1.057 | 33.9789489563515 | 28 | 0.201567231346748 | | | 95.8344101881447 | 24.4950229488922 | 19.4503616042078 | 0.994063341366919 |
| GCST90654629 | HFpEF trans-ethnic meta-analysis | GCST90274809 | IL22RA1 | IVW_RE | 29 | -0.0011444931205739 | 0.0559456760904286 | 0.983678636757495 | Protein SD per 1 log-OR HFpEF | 0.998856161561894 | 0.895-1.115 | 20.402814983268 | 28 | 0.849340878109431 | | | 95.8344101881447 | 24.4950229488922 | 19.4503616042078 | 0.996406871773266 |
| GCST90654629 | HFpEF trans-ethnic meta-analysis | GCST90274810 | IL24 | IVW_RE | 29 | -0.0580827048465183 | 0.0557675443695141 | 0.29763683749237 | Protein SD per 1 log-OR HFpEF | 0.943571906239966 | 0.846-1.053 | 23.906292947274 | 28 | 0.686472169804399 | | | 95.8344101881447 | 24.4950229488922 | 19.4503616042078 | 0.994063341366919 |
| GCST90654629 | HFpEF trans-ethnic meta-analysis | GCST90274811 | IL2RB | IVW_RE | 29 | 0.054309487474061 | 0.0636359901331705 | 0.393415451453393 | Protein SD per 1 log-OR HFpEF | 1.0558113119722 | 0.932-1.196 | 37.5222633580097 | 28 | 0.107783256446156 | | | 95.8344101881447 | 24.4950229488922 | 19.4503616042078 | 0.994063341366919 |
| GCST90654629 | HFpEF trans-ethnic meta-analysis | GCST90274812 | IL33 | IVW_RE | 29 | 0.0611734697845056 | 0.0580394139027702 | 0.29188348879323 | Protein SD per 1 log-OR HFpEF | 1.06308331102597 | 0.949-1.191 | 31.3560423232937 | 28 | 0.301499489048171 | | | 95.8344101881447 | 24.4950229488922 | 19.4503616042078 | 0.994063341366919 |
| GCST90654629 | HFpEF trans-ethnic meta-analysis | GCST90274813 | IL4 | IVW_RE | 29 | 0.0239964585401122 | 0.0577822747886814 | 0.677928890646288 | Protein SD per 1 log-OR HFpEF | 1.02428669041397 | 0.915-1.147 | 30.1053259340402 | 28 | 0.358200673263066 | | | 95.8344101881447 | 24.4950229488922 | 19.4503616042078 | 0.994063341366919 |
| GCST90654629 | HFpEF trans-ethnic meta-analysis | GCST90274814 | IL5 | IVW_RE | 29 | -0.0207684395074268 | 0.0557174111934421 | 0.709337531991688 | Protein SD per 1 log-OR HFpEF | 0.979445739250247 | 0.878-1.092 | 23.6255168764686 | 28 | 0.701138994177097 | | | 95.8344101881447 | 24.4950229488922 | 19.4503616042078 | 0.994063341366919 |
| GCST90654629 | HFpEF trans-ethnic meta-analysis | GCST90274815 | IL6 | IVW_RE | 29 | 0.0673544387840553 | 0.0514969877077166 | 0.19089716068392 | Protein SD per 1 log-OR HFpEF | 1.06967454513773 | 0.967-1.183 | 30.9907731391804 | 28 | 0.317490402101754 | | | 95.8344101881447 | 24.4950229488922 | 19.4503616042078 | 0.994063341366919 |
| GCST90654629 | HFpEF trans-ethnic meta-analysis | GCST90274816 | IL7 | IVW_RE | 29 | 0.0265943589488321 | 0.0491532129839774 | 0.588472936823791 | Protein SD per 1 log-OR HFpEF | 1.02695114472056 | 0.933-1.131 | 27.5153215469385 | 28 | 0.490339456206782 | | | 95.8344101881447 | 24.4950229488922 | 19.4503616042078 | 0.994063341366919 |
| GCST90654629 | HFpEF trans-ethnic meta-analysis | GCST90274833 | KITLG | IVW_RE | 29 | 0.005221014164765 | 0.0524669499908612 | 0.920732925190617 | Protein SD per 1 log-OR HFpEF | 1.00523466741014 | 0.907-1.114 | 32.4557657553584 | 28 | 0.256362173677603 | | | 95.8344101881447 | 24.4950229488922 | 19.4503616042078 | 0.994063341366919 |
| GCST90654629 | HFpEF trans-ethnic meta-analysis | GCST90274819 | LIF | IVW_RE | 29 | 0.0812087591042852 | 0.0551714623773783 | 0.141038662926516 | Protein SD per 1 log-OR HFpEF | 1.08459729249412 | 0.973-1.208 | 20.1576345072114 | 28 | 0.858650326627613 | | | 95.8344101881447 | 24.4950229488922 | 19.4503616042078 | 0.994063341366919 |
| GCST90654629 | HFpEF trans-ethnic meta-analysis | GCST90274820 | LIFR | IVW_RE | 29 | -0.0305366848217965 | 0.053407779848434 | 0.567481374844479 | Protein SD per 1 log-OR HFpEF | 0.969924849894277 | 0.874-1.077 | 23.2146493495006 | 28 | 0.722224383205478 | | | 95.8344101881447 | 24.4950229488922 | 19.4503616042078 | 0.994063341366919 |
| GCST90654629 | HFpEF trans-ethnic meta-analysis | GCST90274840 | LTA | IVW_RE | 29 | -0.0123020351699906 | 0.0556119548135916 | 0.824927318148035 | Protein SD per 1 log-OR HFpEF | 0.987773325518178 | 0.886-1.102 | 24.8806444767857 | 28 | 0.634323803725623 | | | 95.8344101881447 | 24.4950229488922 | 19.4503616042078 | 0.994063341366919 |
| GCST90654629 | HFpEF trans-ethnic meta-analysis | GCST90274826 | MMP1 | IVW_RE | 29 | -0.0206332606727479 | 0.0494263553557537 | 0.676345906445008 | Protein SD per 1 log-OR HFpEF | 0.979578148533175 | 0.889-1.079 | 27.7558012466415 | 28 | 0.477443215004202 | | | 95.8344101881447 | 24.4950229488922 | 19.4503616042078 | 0.994063341366919 |
| GCST90654629 | HFpEF trans-ethnic meta-analysis | GCST90274827 | MMP10 | IVW_RE | 29 | 0.0260023175729042 | 0.0518724552801515 | 0.616178240870515 | Protein SD per 1 log-OR HFpEF | 1.02634332709617 | 0.927-1.136 | 31.1763738270995 | 28 | 0.309304526878151 | | | 95.8344101881447 | 24.4950229488922 | 19.4503616042078 | 0.994063341366919 |
| GCST90654629 | HFpEF trans-ethnic meta-analysis | GCST90274762 | NGF | IVW_RE | 29 | 0.0692736048486788 | 0.0520218649792989 | 0.182983515792741 | Protein SD per 1 log-OR HFpEF | 1.07172939939753 | 0.968-1.187 | 33.4747566654964 | 28 | 0.218702712949851 | | | 95.8344101881447 | 24.4950229488922 | 19.4503616042078 | 0.994063341366919 |
| GCST90654629 | HFpEF trans-ethnic meta-analysis | GCST90274828 | NRTN | IVW_RE | 29 | -0.0068388991768748 | 0.0717013111119473 | 0.924012689804396 | Protein SD per 1 log-OR HFpEF | 0.993184432875285 | 0.863-1.143 | 47.7737490239141 | 28 | 0.0113330500657574 | | | 95.8344101881447 | 24.4950229488922 | 19.4503616042078 | 0.994063341366919 |
| GCST90654629 | HFpEF trans-ethnic meta-analysis | GCST90274829 | NTF3 | IVW_RE | 29 | 0.021960891328474 | 0.0486856548155845 | 0.651935353358426 | Protein SD per 1 log-OR HFpEF | 1.0222038066558 | 0.929-1.125 | 17.4589946461845 | 28 | 0.938964047955756 | | | 95.8344101881447 | 24.4950229488922 | 19.4503616042078 | 0.994063341366919 |
| GCST90654629 | HFpEF trans-ethnic meta-analysis | GCST90274831 | OSM | IVW_RE | 29 | 0.0246702404181979 | 0.0493223376264588 | 0.616945576262331 | Protein SD per 1 log-OR HFpEF | 1.02497706878003 | 0.931-1.129 | 23.5733727295259 | 28 | 0.703840918496904 | | | 95.8344101881447 | 24.4950229488922 | 19.4503616042078 | 0.994063341366919 |
| GCST90654629 | HFpEF trans-ethnic meta-analysis | GCST90274847 | PLAU | IVW_RE | 29 | -0.106852439499583 | 0.0511810512287632 | 0.0368218030823702 | Protein SD per 1 log-OR HFpEF | 0.898658269671025 | 0.813-0.993 | 31.0169063497435 | 28 | 0.316330302039322 | | | 95.8344101881447 | 24.4950229488922 | 19.4503616042078 | 0.994063341366919 |
| GCST90654629 | HFpEF trans-ethnic meta-analysis | GCST90274786 | S100A12 | IVW_RE | 29 | -0.0101782125751436 | 0.0492220740097243 | 0.836180532078659 | Protein SD per 1 log-OR HFpEF | 0.989873410139695 | 0.899-1.090 | 23.6190454884316 | 28 | 0.70147470692901 | | | 95.8344101881447 | 24.4950229488922 | 19.4503616042078 | 0.994063341366919 |
| GCST90654629 | HFpEF trans-ethnic meta-analysis | GCST90274834 | SIRT2 | IVW_RE | 29 | -0.0310730278573192 | 0.0591567121742865 | 0.599398074766335 | Protein SD per 1 log-OR HFpEF | 0.969404776937278 | 0.863-1.089 | 40.7016098547552 | 28 | 0.0571818536603622 | | | 95.8344101881447 | 24.4950229488922 | 19.4503616042078 | 0.994063341366919 |
| GCST90654629 | HFpEF trans-ethnic meta-analysis | GCST90274835 | SLAMF1 | IVW_RE | 29 | -0.0115606765786867 | 0.0504443816619757 | 0.818731586689729 | Protein SD per 1 log-OR HFpEF | 0.988505891272717 | 0.895-1.091 | 29.6547536974232 | 28 | 0.379908342402111 | | | 95.8344101881447 | 24.4950229488922 | 19.4503616042078 | 0.994063341366919 |
| GCST90654629 | HFpEF trans-ethnic meta-analysis | GCST90274837 | STAMBP | IVW_RE | 29 | -0.0236864181383321 | 0.0619834971246206 | 0.702356990427779 | Protein SD per 1 log-OR HFpEF | 0.976591903254149 | 0.865-1.103 | 45.3523840703796 | 28 | 0.0203151088521332 | | | 95.8344101881447 | 24.4950229488922 | 19.4503616042078 | 0.994063341366919 |
| GCST90654629 | HFpEF trans-ethnic meta-analysis | GCST90274836 | SULT1A1 | IVW_RE | 29 | 0.0142692423751018 | 0.0568060479313742 | 0.801665430100446 | Protein SD per 1 log-OR HFpEF | 1.0143715339762 | 0.907-1.134 | 28.6336514721789 | 28 | 0.431280781078411 | | | 95.8344101881447 | 24.4950229488922 | 19.4503616042078 | 0.994063341366919 |
| GCST90654629 | HFpEF trans-ethnic meta-analysis | GCST90274838 | TGFA | IVW_RE | 29 | 0.0625161660060278 | 0.0488884263786177 | 0.200984452193062 | Protein SD per 1 log-OR HFpEF | 1.0645116676808 | 0.967-1.172 | 20.7580586792881 | 28 | 0.835289458485296 | | | 95.8344101881447 | 24.4950229488922 | 19.4503616042078 | 0.994063341366919 |
| GCST90654629 | HFpEF trans-ethnic meta-analysis | GCST90274818 | TGFB1 | IVW_RE | 29 | 0.0108330939165238 | 0.0529995033291665 | 0.838040997472247 | Protein SD per 1 log-OR HFpEF | 1.01089198434148 | 0.911-1.122 | 33.1389439229556 | 28 | 0.230665799704179 | | | 95.8344101881447 | 24.4950229488922 | 19.4503616042078 | 0.994063341366919 |
| GCST90654629 | HFpEF trans-ethnic meta-analysis | GCST90274839 | TNF | IVW_RE | 29 | 0.0367595167562153 | 0.0568056334459098 | 0.517560488309373 | Protein SD per 1 log-OR HFpEF | 1.03744350305808 | 0.928-1.160 | 29.6103335025082 | 28 | 0.382082298861129 | | | 95.8344101881447 | 24.4950229488922 | 19.4503616042078 | 0.994063341366919 |
| GCST90654629 | HFpEF trans-ethnic meta-analysis | GCST90274830 | TNFRSF11B | IVW_RE | 29 | 0.0378165815666862 | 0.0468132822012397 | 0.419195735820034 | Protein SD per 1 log-OR HFpEF | 1.03854072789473 | 0.947-1.138 | 20.6447738911005 | 28 | 0.839841575663164 | | | 95.8344101881447 | 24.4950229488922 | 19.4503616042078 | 0.994063341366919 |
| GCST90654629 | HFpEF trans-ethnic meta-analysis | GCST90274841 | TNFRSF9 | IVW_RE | 29 | -0.0582350194427499 | 0.0553604269259545 | 0.292833941437394 | Protein SD per 1 log-OR HFpEF | 0.943428197410805 | 0.846-1.052 | 26.8938207010001 | 28 | 0.524034734638985 | | | 95.8344101881447 | 24.4950229488922 | 19.4503616042078 | 0.994063341366919 |
| GCST90654629 | HFpEF trans-ethnic meta-analysis | GCST90274843 | TNFSF10 | IVW_RE | 29 | -0.0209674499009703 | 0.0597220988629687 | 0.725525625685485 | Protein SD per 1 log-OR HFpEF | 0.979250838762479 | 0.871-1.101 | 41.8872417535628 | 28 | 0.0444308233959312 | | | 95.8344101881447 | 24.4950229488922 | 19.4503616042078 | 0.994063341366919 |
| GCST90654629 | HFpEF trans-ethnic meta-analysis | GCST90274844 | TNFSF11 | IVW_RE | 29 | 0.0227378596336511 | 0.0489253728584215 | 0.64211353376855 | Protein SD per 1 log-OR HFpEF | 1.02299833523679 | 0.929-1.126 | 24.7456311729148 | 28 | 0.641642387645651 | | | 95.8344101881447 | 24.4950229488922 | 19.4503616042078 | 0.994063341366919 |
| GCST90654629 | HFpEF trans-ethnic meta-analysis | GCST90274846 | TNFSF12 | IVW_RE | 29 | -0.0513245852039847 | 0.0493431427581598 | 0.298267249076894 | Protein SD per 1 log-OR HFpEF | 0.949970274189462 | 0.862-1.046 | 28.7707660305497 | 28 | 0.424222931422499 | | | 95.8344101881447 | 24.4950229488922 | 19.4503616042078 | 0.994063341366919 |
| GCST90654629 | HFpEF trans-ethnic meta-analysis | GCST90274842 | TNFSF14 | IVW_RE | 29 | 0.0140937171082476 | 0.0639951181818645 | 0.825691154515308 | Protein SD per 1 log-OR HFpEF | 1.01419350176704 | 0.895-1.150 | 36.9742548965455 | 28 | 0.119429369414436 | | | 95.8344101881447 | 24.4950229488922 | 19.4503616042078 | 0.994063341366919 |
| GCST90654629 | HFpEF trans-ethnic meta-analysis | GCST90274845 | TSLP | IVW_RE | 29 | 0.0114686175498875 | 0.0557558999461033 | 0.83703045751591 | Protein SD per 1 log-OR HFpEF | 1.01153463427629 | 0.907-1.128 | 26.2432038928261 | 28 | 0.559678188171603 | | | 95.8344101881447 | 24.4950229488922 | 19.4503616042078 | 0.994063341366919 |
| GCST90654629 | HFpEF trans-ethnic meta-analysis | GCST90274848 | VEGFA | IVW_RE | 29 | 0.0423313127889085 | 0.0486918252778121 | 0.384643656313597 | Protein SD per 1 log-OR HFpEF | 1.04324006027368 | 0.948-1.148 | 20.677334238772 | 28 | 0.838539968912236 | | | 95.8344101881447 | 24.4950229488922 | 19.4503616042078 | 0.994063341366919 |

| exposure_gcst | exposure | outcome_gcst | outcome | method | n_iv | beta | se | p | beta_units | mean_F | min_F | method_note |
|---|---|---|---|---|---|---|---|---|---|---|---|---|

| gcst | gene | trait | n_candidate | n_no_rsid | n_clump_input | n_retained | n_palindrome_ambig_removed | n_F_lt10_removed | n_iv_after_filters | n_iv_HFpEF | n_iv_HFrEF | n_iv_BBJ |
|---|---|---|---|---|---|---|---|---|---|---|---|---|
| GCST90274758 | EIF4EBP1 | Eukaryotic translation initiation factor 4E-binding protein | 153 | 1 | 152 | 2 | 0 | 0 | 2 | 2 | 2 | 2 |
| GCST90274759 | ADA | Adenosine deaminase levels | 318 | 1 | 317 | 3 | 0 | 0 | 3 | 1 | 1 | 2 |
| GCST90274760 | ARTN | Artemin levels | 0 | 0 | 0 | 0 | 0 | 0 | 0 | 0 | 0 | 0 |
| GCST90274761 | AXIN1 | Axin-1 levels | 1 | 1 | 0 | 0 | 0 | 0 | 0 | 0 | 0 | 0 |
| GCST90274762 | NGF | Beta-nerve growth factor levels | 46 | 0 | 46 | 2 | 0 | 0 | 2 | 0 | 0 | 2 |
| GCST90274763 | CASP8 | Caspase 8 levels | 89 | 0 | 89 | 1 | 0 | 0 | 1 | 0 | 0 | 0 |
| GCST90274764 | CCL11 | Eotaxin levels | 339 | 0 | 339 | 6 | 0 | 0 | 6 | 3 | 3 | 4 |
| GCST90274765 | CCL19 | C-C motif chemokine 19 levels | 3137 | 18 | 3119 | 6 | 2 | 0 | 4 | 3 | 3 | 3 |
| GCST90274766 | CCL20 | C-C motif chemokine 20 levels | 58 | 0 | 58 | 2 | 0 | 0 | 2 | 2 | 2 | 2 |
| GCST90274767 | CCL23 | C-C motif chemokine 23 levels | 541 | 0 | 541 | 4 | 0 | 0 | 4 | 3 | 3 | 3 |
| GCST90274768 | CCL25 | C-C motif chemokine 25 levels | 1556 | 2 | 1554 | 7 | 1 | 0 | 6 | 4 | 4 | 4 |
| GCST90274769 | CCL28 | C-C motif chemokine 28 levels | 27 | 0 | 27 | 5 | 1 | 0 | 4 | 0 | 0 | 2 |
| GCST90274770 | CCL4 | C-C motif chemokine 4 levels | 1620 | 4 | 1616 | 4 | 0 | 0 | 4 | 1 | 1 | 1 |
| GCST90274771 | CD244 | Natural killer cell receptor 2B4 levels | 522 | 1 | 521 | 6 | 0 | 0 | 6 | 3 | 3 | 4 |
| GCST90274772 | CD40LG | CD40L receptor levels | 452 | 1 | 451 | 4 | 0 | 0 | 4 | 2 | 2 | 2 |
| GCST90274773 | CD5 | T-cell surface glycoprotein CD5 levels | 367 | 1 | 366 | 6 | 0 | 0 | 6 | 2 | 2 | 3 |
| GCST90274774 | CD6 | T-cell surface glycoprotein CD6 isoform levels | 768 | 0 | 768 | 3 | 0 | 0 | 3 | 2 | 2 | 2 |
| GCST90274775 | CDCP1 | CUB domain-containing protein 1 levels | 1338 | 1 | 1337 | 5 | 0 | 0 | 5 | 5 | 5 | 5 |
| GCST90274776 | CSF1 | Macrophage colony-stimulating factor 1 levels | 177 | 0 | 177 | 1 | 0 | 0 | 1 | 1 | 1 | 1 |
| GCST90274777 | CST5 | Cystatin D levels | 2593 | 4 | 2589 | 9 | 1 | 0 | 8 | 5 | 5 | 7 |
| GCST90274778 | CX3CL1 | Fractalkine levels | 775 | 2 | 773 | 5 | 1 | 0 | 4 | 3 | 3 | 3 |
| GCST90274779 | CXCL1 | C-X-C motif chemokine 1 levels | 298 | 0 | 298 | 3 | 0 | 0 | 3 | 2 | 2 | 2 |
| GCST90274780 | CXCL10 | C-X-C motif chemokine 10 levels | 223 | 2 | 221 | 5 | 0 | 0 | 5 | 1 | 1 | 1 |
| GCST90274781 | CXCL11 | C-X-C motif chemokine 11 levels | 696 | 3 | 693 | 4 | 0 | 0 | 4 | 2 | 2 | 2 |
| GCST90274782 | CXCL5 | C-X-C motif chemokine 5 levels | 1178 | 0 | 1178 | 7 | 0 | 0 | 7 | 3 | 3 | 5 |
| GCST90274783 | CXCL6 | C-X-C motif chemokine 6 levels | 448 | 1 | 447 | 3 | 0 | 0 | 3 | 1 | 1 | 2 |
| GCST90274784 | CXCL9 | C-X-C motif chemokine 9 levels | 265 | 1 | 264 | 4 | 0 | 0 | 4 | 1 | 1 | 1 |
| GCST90274785 | DNER | Delta and Notch-like epidermal growth factor-related re | 650 | 1 | 649 | 4 | 0 | 0 | 4 | 0 | 0 | 3 |
| GCST90274786 | S100A12 | Protein S100-A12 levels | 110 | 0 | 110 | 2 | 0 | 0 | 2 | 2 | 2 | 2 |
| GCST90274787 | FGF19 | Fibroblast growth factor 19 levels | 300 | 1 | 299 | 3 | 0 | 0 | 3 | 2 | 2 | 2 |
| GCST90274788 | FGF21 | Fibroblast growth factor 21 levels | 432 | 0 | 432 | 4 | 0 | 0 | 4 | 3 | 3 | 4 |
| GCST90274789 | FGF23 | Fibroblast growth factor 23 levels | 57 | 0 | 57 | 2 | 0 | 0 | 2 | 1 | 1 | 2 |
| GCST90274790 | FGF5 | Fibroblast growth factor 5 levels | 413 | 1 | 412 | 3 | 0 | 0 | 3 | 3 | 3 | 3 |
| GCST90274791 | FLT3LG | Fms-related tyrosine kinase 3 ligand levels | 417 | 1 | 416 | 9 | 0 | 0 | 9 | 3 | 3 | 5 |
| GCST90274792 | GDNF | Glial cell line-derived neurotrophic factor levels | 436 | 1 | 435 | 5 | 0 | 0 | 5 | 2 | 2 | 3 |
| GCST90274793 | HGF | Hepatocyte growth factor levels | 171 | 0 | 171 | 2 | 0 | 0 | 2 | 1 | 1 | 1 |
| GCST90274794 | IFNG | Interferon gamma levels | 0 | 0 | 0 | 0 | 0 | 0 | 0 | 0 | 0 | 0 |
| GCST90274795 | IL10 | Interleukin-10 levels | 800 | 2 | 798 | 4 | 0 | 0 | 4 | 1 | 1 | 1 |
| GCST90274796 | IL10RA | Interleukin-10 receptor subunit alpha levels | 0 | 0 | 0 | 0 | 0 | 0 | 0 | 0 | 0 | 0 |
| GCST90274797 | IL10RB | Interleukin-10 receptor subunit beta levels | 470 | 0 | 470 | 3 | 0 | 0 | 3 | 2 | 2 | 2 |
| GCST90274798 | IL12B | Interleukin-12 subunit beta levels | 2371 | 2 | 2369 | 14 | 0 | 0 | 14 | 8 | 8 | 10 |
| GCST90274799 | IL13 | Interleukin-13 levels | 6 | 0 | 6 | 1 | 0 | 0 | 1 | 1 | 1 | 1 |
| GCST90274800 | IL15RA | Interleukin-15 receptor subunit alpha levels | 316 | 1 | 315 | 3 | 0 | 0 | 3 | 1 | 1 | 1 |
| GCST90274801 | IL17A | Interleukin-17A levels | 0 | 0 | 0 | 0 | 0 | 0 | 0 | 0 | 0 | 0 |
| GCST90274802 | IL17C | Interleukin-17C levels | 39 | 0 | 39 | 2 | 0 | 0 | 2 | 1 | 1 | 1 |
| GCST90274803 | IL18 | Interleukin-18 levels | 1064 | 1 | 1063 | 4 | 0 | 0 | 4 | 1 | 1 | 2 |
| GCST90274804 | IL18R1 | Interleukin-18 receptor 1 levels | 2361 | 3 | 2358 | 6 | 0 | 0 | 6 | 2 | 2 | 2 |
| GCST90274805 | IL1A | Interleukin-1-alpha levels | 505 | 8 | 497 | 2 | 0 | 0 | 2 | 1 | 1 | 1 |
| GCST90274806 | IL2 | Interleukin-2 levels | 0 | 0 | 0 | 0 | 0 | 0 | 0 | 0 | 0 | 0 |
| GCST90274807 | IL20 | Interleukin-20 levels | 0 | 0 | 0 | 0 | 0 | 0 | 0 | 0 | 0 | 0 |
| GCST90274808 | IL20RA | Interleukin-20 receptor subunit alpha levels | 2 | 0 | 2 | 1 | 0 | 0 | 1 | 1 | 1 | 1 |
| GCST90274809 | IL22RA1 | Interleukin-22 receptor subunit alpha-1 levels | 0 | 0 | 0 | 0 | 0 | 0 | 0 | 0 | 0 | 0 |
| GCST90274810 | IL24 | Interleukin-24 levels | 0 | 0 | 0 | 0 | 0 | 0 | 0 | 0 | 0 | 0 |

| gcst | gene | trait | n_candidate | n_no_rsid | n_clump_input | n_retained | n_palindrome_ambig_removed | n_F_lt10_removed | n_iv_after_filters | n_iv_HFpEF | n_iv_HFrEF | n_iv_BBJ |
|---|---|---|---|---|---|---|---|---|---|---|---|---|
| GCST90274811 | IL2RB | Interleukin-2 receptor subunit beta levels | 0 | 0 | 0 | 0 | 0 | 0 | 0 | 0 | 0 | 0 |
| GCST90274812 | IL33 | Interleukin-33 levels | 0 | 0 | 0 | 0 | 0 | 0 | 0 | 0 | 0 | 0 |
| GCST90274813 | IL4 | Interleukin-4 levels | 0 | 0 | 0 | 0 | 0 | 0 | 0 | 0 | 0 | 0 |
| GCST90274814 | IL5 | Interleukin-5 levels | 0 | 0 | 0 | 0 | 0 | 0 | 0 | 0 | 0 | 0 |
| GCST90274815 | IL6 | Interleukin-6 levels | 187 | 0 | 187 | 1 | 0 | 0 | 1 | 1 | 1 | 1 |
| GCST90274816 | IL7 | Interleukin-7 levels | 145 | 0 | 145 | 1 | 0 | 0 | 1 | 0 | 0 | 0 |
| GCST90274817 | CXCL8 | Interleukin-8 levels | 112 | 0 | 112 | 2 | 0 | 0 | 2 | 2 | 2 | 2 |
| GCST90274818 | TGFB1 | Latency-associated peptide transforming growth factor [illegible] | 84 | 0 | 84 | 2 | 0 | 0 | 2 | 0 | 0 | 0 |
| GCST90274819 | LIF | Leukemia inhibitory factor levels | 0 | 0 | 0 | 0 | 0 | 0 | 0 | 0 | 0 | 0 |
| GCST90274820 | LIFR | Leukemia inhibitory factor receptor levels | 396 | 0 | 396 | 3 | 0 | 0 | 3 | 1 | 1 | 2 |
| GCST90274821 | CCL2 | Monocyte chemoattractant protein-1 levels | 1168 | 0 | 1168 | 4 | 0 | 0 | 4 | 3 | 3 | 4 |
| GCST90274822 | CCL8 | Monocyte chemoattractant protein 2 levels | 729 | 2 | 727 | 5 | 0 | 0 | 5 | 2 | 2 | 2 |
| GCST90274823 | CCL7 | Monocyte chemoattractant protein-3 levels | 243 | 0 | 243 | 5 | 0 | 0 | 5 | 3 | 3 | 4 |
| GCST90274824 | CCL13 | Monocyte chemoattractant protein-4 levels | 1023 | 0 | 1023 | 6 | 0 | 0 | 6 | 4 | 4 | 5 |
| GCST90274825 | CCL3 | Macrophage inflammatory protein 1a levels | 449 | 1 | 448 | 6 | 0 | 0 | 6 | 4 | 4 | 5 |
| GCST90274826 | MMP1 | Matrix metalloproteinase-1 levels | 1273 | 0 | 1273 | 8 | 1 | 0 | 7 | 4 | 4 | 5 |
| GCST90274827 | MMP10 | Matrix metalloproteinase-10 levels | 1231 | 1 | 1230 | 6 | 1 | 0 | 5 | 0 | 0 | 0 |
| GCST90274828 | NRTN | Neurturin levels | 0 | 0 | 0 | 0 | 0 | 0 | 0 | 0 | 0 | 0 |
| GCST90274829 | NTF3 | Neurotrophin-3 levels | 30 | 0 | 30 | 2 | 1 | 0 | 1 | 1 | 1 | 1 |
| GCST90274830 | TNFRSF11B | Osteoprotegerin levels | 444 | 1 | 443 | 5 | 1 | 0 | 4 | 1 | 1 | 2 |
| GCST90274831 | OSM | Oncostatin-M levels | 282 | 0 | 282 | 5 | 0 | 0 | 5 | 3 | 3 | 3 |
| GCST90274832 | CD274 | Programmed cell death 1 ligand 1 levels | 53 | 0 | 53 | 1 | 0 | 0 | 1 | 1 | 1 | 1 |
| GCST90274833 | KITLG | Stem cell factor levels | 969 | 2 | 967 | 11 | 0 | 0 | 11 | 8 | 8 | 9 |
| GCST90274834 | SIRT2 | SIR2-like protein 2 levels | 8 | 0 | 8 | 1 | 0 | 0 | 1 | 0 | 0 | 0 |
| GCST90274835 | SLAMF1 | Signaling lymphocytic activation molecule levels | 539 | 1 | 538 | 9 | 1 | 0 | 8 | 4 | 4 | 5 |
| GCST90274836 | SULT1A1 | Sulfotransferase 1A1 levels | 747 | 1 | 746 | 3 | 0 | 0 | 3 | 3 | 3 | 3 |
| GCST90274837 | STAMBP | STAM binding protein levels | 0 | 0 | 0 | 0 | 0 | 0 | 0 | 0 | 0 | 0 |
| GCST90274838 | TGFA | Transforming growth factor-alpha levels | 50 | 0 | 50 | 2 | 0 | 0 | 2 | 1 | 1 | 1 |
| GCST90274839 | TNF | Tumor necrosis factor levels | 0 | 0 | 0 | 0 | 0 | 0 | 0 | 0 | 0 | 0 |
| GCST90274840 | LTA | TNF-beta levels | 7082 | 5 | 7077 | 7 | 1 | 0 | 6 | 2 | 2 | 3 |
| GCST90274841 | TNFRSF9 | Tumor necrosis factor receptor superfamily member 9 le[illegible] | 322 | 1 | 321 | 2 | 0 | 0 | 2 | 2 | 2 | 2 |
| GCST90274842 | TNFSF14 | Tumor necrosis factor ligand superfamily member 14 lev[illegible] | 85 | 0 | 85 | 4 | 0 | 0 | 4 | 1 | 1 | 1 |
| GCST90274843 | TNFSF10 | TNF-related apoptosis-inducing ligand levels | 721 | 1 | 720 | 10 | 1 | 0 | 9 | 3 | 3 | 4 |
| GCST90274844 | TNFSF11 | TNF-related activation-induced cytokine levels | 553 | 1 | 552 | 7 | 0 | 0 | 7 | 3 | 3 | 4 |
| GCST90274845 | TSLP | Thymic stromal lymphopoietin levels | 1 | 0 | 1 | 1 | 0 | 0 | 1 | 0 | 0 | 1 |
| GCST90274846 | TNFSF12 | Tumor necrosis factor ligand superfamily member 12 lev[illegible] | 550 | 1 | 549 | 8 | 1 | 0 | 7 | 3 | 3 | 3 |
| GCST90274847 | PLAU | Urokinase-type plasminogen activator levels | 617 | 0 | 617 | 8 | 0 | 0 | 8 | 4 | 4 | 5 |
| GCST90274848 | VEGFA | Vascular endothelial growth factor A levels | 416 | 0 | 416 | 6 | 1 | 0 | 5 | 1 | 1 | 3 |

| analysis | outcome | gcst | gene | n_iv | mean_F | min_F | R2_source | R2_used | case_n | ctrl_n | power_OR1.03 | power_OR1.05 | power_OR1.10 | power_OR1.15 | power_OR1.20 | power_OR1.25 | OR_at_80pct |
|---|---|---|---|---|---|---|---|---|---|---|---|---|---|---|---|---|---|
| sens | HFpEF_BBJ | GCST90274759 | ADA | 10 | 38.4129519183604 | 19.8512971476825 | empirical_F_mean | 0.0260066878586298 | 7154 | 197577 | 0.0589 | 0.0957 | 0.2465 | 0.462 | 0.6789 | 0.8405 | 1.23515490646946 |
| sens | HFpEF_BBJ | GCST90274759 | ADA | 10 | 38.4129519183604 | 19.8512971476825 | empirical_F_min | 0.0134568175531439 | 7154 | 197577 | 0.047 | 0.0681 | 0.1484 | 0.268 | 0.4145 | 0.5661 | 1.34514945105292 |
| sens | HFpEF_BBJ | GCST90274759 | ADA | 10 | 38.4129519183604 | 19.8512971476825 | scenario_1% | 0.01 | 7154 | 197577 | 0.0432 | 0.06 | 0.1211 | 0.2107 | 0.324 | 0.4495 | 1.41401339381371 |
| sens | HFpEF_BBJ | GCST90274759 | ADA | 10 | 38.4129519183604 | 19.8512971476825 | scenario_2% | 0.02 | 7154 | 197577 | 0.0534 | 0.0827 | 0.1998 | 0.3726 | 0.566 | 0.7365 | 1.273273756437 |
| sens | HFpEF_BBJ | GCST90274759 | ADA | 10 | 38.4129519183604 | 19.8512971476825 | scenario_5% | 0.05 | 7154 | 197577 | 0.0791 | 0.146 | 0.4236 | 0.7342 | 0.9196 | 0.9839 | 1.16364503770443 |
| sens | HFpEF_BBJ | GCST90274760 | ARTN | 18 | 21.6794085388804 | 19.6304113916806 | empirical_F_mean | 0.0264496294716826 | 7154 | 197577 | 0.0593 | 0.0966 | 0.2499 | 0.4682 | 0.6863 | 0.8466 | 1.23291819311837 |
| sens | HFpEF_BBJ | GCST90274760 | ARTN | 18 | 21.6794085388804 | 19.6304113916806 | empirical_F_min | 0.023953108585027 | 7154 | 197577 | 0.0571 | 0.0913 | 0.2306 | 0.4323 | 0.6432 | 0.8099 | 1.24640194704403 |
| sens | HFpEF_BBJ | GCST90274760 | ARTN | 18 | 21.6794085388804 | 19.6304113916806 | scenario_1% | 0.01 | 7154 | 197577 | 0.0432 | 0.06 | 0.1211 | 0.2107 | 0.324 | 0.4495 | 1.41401339381371 |
| sens | HFpEF_BBJ | GCST90274760 | ARTN | 18 | 21.6794085388804 | 19.6304113916806 | scenario_2% | 0.02 | 7154 | 197577 | 0.0534 | 0.0827 | 0.1998 | 0.3726 | 0.566 | 0.7365 | 1.273273756437 |
| sens | HFpEF_BBJ | GCST90274760 | ARTN | 18 | 21.6794085388804 | 19.6304113916806 | scenario_5% | 0.05 | 7154 | 197577 | 0.0791 | 0.146 | 0.4236 | 0.7342 | 0.9196 | 0.9839 | 1.16364503770443 |
| sens | HFpEF_BBJ | GCST90274761 | AXIN1 | 7 | 22.1204125470497 | 19.5613260663934 | empirical_F_mean | 0.0104948911558067 | 7154 | 197577 | 0.0438 | 0.0612 | 0.125 | 0.219 | 0.3373 | 0.4673 | 1.40174479544376 |
| sens | HFpEF_BBJ | GCST90274761 | AXIN1 | 7 | 22.1204125470497 | 19.5613260663934 | empirical_F_min | 0.0092823586221206 | 7154 | 197577 | 0.0424 | 0.0583 | 0.1153 | 0.1987 | 0.3045 | 0.4231 | 1.43384330331834 |
| sens | HFpEF_BBJ | GCST90274761 | AXIN1 | 7 | 22.1204125470497 | 19.5613260663934 | scenario_1% | 0.01 | 7154 | 197577 | 0.0432 | 0.06 | 0.1211 | 0.2107 | 0.324 | 0.4495 | 1.41401339381371 |
| sens | HFpEF_BBJ | GCST90274761 | AXIN1 | 7 | 22.1204125470497 | 19.5613260663934 | scenario_2% | 0.02 | 7154 | 197577 | 0.0534 | 0.0827 | 0.1998 | 0.3726 | 0.566 | 0.7365 | 1.273273756437 |
| sens | HFpEF_BBJ | GCST90274761 | AXIN1 | 7 | 22.1204125470497 | 19.5613260663934 | scenario_5% | 0.05 | 7154 | 197577 | 0.0791 | 0.146 | 0.4236 | 0.7342 | 0.9196 | 0.9839 | 1.16364503770443 |
| sens | HFpEF_BBJ | GCST90274763 | CASP8 | 13 | 21.5607606287223 | 19.6864093823553 | empirical_F_mean | 0.0189981179947671 | 7154 | 197577 | 0.0525 | 0.0805 | 0.192 | 0.357 | 0.5447 | 0.7146 | 1.28153517655793 |
| sens | HFpEF_BBJ | GCST90274763 | CASP8 | 13 | 21.5607606287223 | 19.6864093823553 | empirical_F_min | 0.0173487501610559 | 7154 | 197577 | 0.0509 | 0.0769 | 0.179 | 0.331 | 0.5081 | 0.6753 | 1.29685118862148 |
| sens | HFpEF_BBJ | GCST90274763 | CASP8 | 13 | 21.5607606287223 | 19.6864093823553 | scenario_1% | 0.01 | 7154 | 197577 | 0.0432 | 0.06 | 0.1211 | 0.2107 | 0.324 | 0.4495 | 1.41401339381371 |
| sens | HFpEF_BBJ | GCST90274763 | CASP8 | 13 | 21.5607606287223 | 19.6864093823553 | scenario_2% | 0.02 | 7154 | 197577 | 0.0534 | 0.0827 | 0.1998 | 0.3726 | 0.566 | 0.7365 | 1.273273756437 |
| sens | HFpEF_BBJ | GCST90274763 | CASP8 | 13 | 21.5607606287223 | 19.6864093823553 | scenario_5% | 0.05 | 7154 | 197577 | 0.0791 | 0.146 | 0.4236 | 0.7342 | 0.9196 | 0.9839 | 1.16364503770443 |
| main | HFpEF_BBJ | GCST90274764 | CCL11 | 4 | 45.596459864369 | 37.8271242014812 | empirical_F_mean | 0.0123420503430874 | 7154 | 197577 | 0.0458 | 0.0655 | 0.1396 | 0.2496 | 0.386 | 0.5305 | 1.36367579347737 |
| sens | HFpEF_BBJ | GCST90274764 | CCL11 | 16 | 27.6545293114028 | 19.642624 | empirical_F_mean | 0.0299785112248889 | 7154 | 197577 | 0.0624 | 0.1041 | 0.2771 | 0.5167 | 0.74 | 0.8877 | 1.2170587152107 |
| main | HFpEF_BBJ | GCST90274764 | CCL11 | 4 | 45.596459864369 | 37.8271242014812 | empirical_F_min | 0.0102444324861456 | 7154 | 197577 | 0.0435 | 0.0606 | 0.123 | 0.2148 | 0.3306 | 0.4583 | 1.40782322211325 |
| sens | HFpEF_BBJ | GCST90274764 | CCL11 | 16 | 27.6545293114028 | 19.642624 | empirical_F_min | 0.021304880548603 | 7154 | 197577 | 0.0546 | 0.0856 | 0.21 | 0.3926 | 0.5927 | 0.763 | 1.26349306702482 |
| main | HFpEF_BBJ | GCST90274764 | CCL11 | 4 | 45.596459864369 | 37.8271242014812 | scenario_1% | 0.01 | 7154 | 197577 | 0.0432 | 0.06 | 0.1211 | 0.2107 | 0.324 | 0.4495 | 1.41401339381371 |
| sens | HFpEF_BBJ | GCST90274764 | CCL11 | 16 | 27.6545293114028 | 19.642624 | scenario_1% | 0.01 | 7154 | 197577 | 0.0432 | 0.06 | 0.1211 | 0.2107 | 0.324 | 0.4495 | 1.41401339381371 |
| main | HFpEF_BBJ | GCST90274764 | CCL11 | 4 | 45.596459864369 | 37.8271242014812 | scenario_2% | 0.02 | 7154 | 197577 | 0.0534 | 0.0827 | 0.1998 | 0.3726 | 0.566 | 0.7365 | 1.273273756437 |
| sens | HFpEF_BBJ | GCST90274764 | CCL11 | 16 | 27.6545293114028 | 19.642624 | scenario_2% | 0.02 | 7154 | 197577 | 0.0534 | 0.0827 | 0.1998 | 0.3726 | 0.566 | 0.7365 | 1.273273756437 |
| main | HFpEF_BBJ | GCST90274764 | CCL11 | 4 | 45.596459864369 | 37.8271242014812 | scenario_5% | 0.05 | 7154 | 197577 | 0.0791 | 0.146 | 0.4236 | 0.7342 | 0.9196 | 0.9839 | 1.16364503770443 |
| sens | HFpEF_BBJ | GCST90274764 | CCL11 | 16 | 27.6545293114028 | 19.642624 | scenario_5% | 0.05 | 7154 | 197577 | 0.0791 | 0.146 | 0.4236 | 0.7342 | 0.9196 | 0.9839 | 1.16364503770443 |
| main | HFpEF_BBJ | GCST90274824 | CCL13 | 5 | 176.101261713165 | 81.5422579003901 | empirical_F_mean | 0.0590622704466821 | 7154 | 197577 | 0.0864 | 0.1647 | 0.4844 | 0.8024 | 0.955 | 0.9937 | 1.14950484872903 |
| sens | HFpEF_BBJ | GCST90274824 | CCL13 | 19 | 62.2869965067736 | 19.5354232166295 | empirical_F_mean | 0.0799939148069883 | 7154 | 197577 | 0.1029 | 0.2078 | 0.6085 | 0.905 | 0.9891 | 0.9994 | 1.12702353482647 |
| main | HFpEF_BBJ | GCST90274824 | CCL13 | 5 | 176.101261713165 | 81.5422579003901 | empirical_F_min | 0.0275228761901637 | 7154 | 197577 | 0.0603 | 0.0989 | 0.2582 | 0.4833 | 0.7035 | 0.8603 | 1.22774463792333 |
| sens | HFpEF_BBJ | GCST90274824 | CCL13 | 19 | 62.2869965067736 | 19.5354232166295 | empirical_F_min | 0.0251616547340416 | 7154 | 197577 | 0.0582 | 0.0939 | 0.24 | 0.4498 | 0.6646 | 0.8285 | 1.239600226584 |
| main | HFpEF_BBJ | GCST90274824 | CCL13 | 5 | 176.101261713165 | 81.5422579003901 | scenario_1% | 0.01 | 7154 | 197577 | 0.0432 | 0.06 | 0.1211 | 0.2107 | 0.324 | 0.4495 | 1.41401339381371 |
| sens | HFpEF_BBJ | GCST90274824 | CCL13 | 19 | 62.2869965067736 | 19.5354232166295 | scenario_1% | 0.01 | 7154 | 197577 | 0.0432 | 0.06 | 0.1211 | 0.2107 | 0.324 | 0.4495 | 1.41401339381371 |
| main | HFpEF_BBJ | GCST90274824 | CCL13 | 5 | 176.101261713165 | 81.5422579003901 | scenario_2% | 0.02 | 7154 | 197577 | 0.0534 | 0.0827 | 0.1998 | 0.3726 | 0.566 | 0.7365 | 1.273273756437 |
| sens | HFpEF_BBJ | GCST90274824 | CCL13 | 19 | 62.2869965067736 | 19.5354232166295 | scenario_2% | 0.02 | 7154 | 197577 | 0.0534 | 0.0827 | 0.1998 | 0.3726 | 0.566 | 0.7365 | 1.273273756437 |
| main | HFpEF_BBJ | GCST90274824 | CCL13 | 5 | 176.101261713165 | 81.5422579003901 | scenario_5% | 0.05 | 7154 | 197577 | 0.0791 | 0.146 | 0.4236 | 0.7342 | 0.9196 | 0.9839 | 1.16364503770443 |
| sens | HFpEF_BBJ | GCST90274824 | CCL13 | 19 | 62.2869965067736 | 19.5354232166295 | scenario_5% | 0.05 | 7154 | 197577 | 0.0791 | 0.146 | 0.4236 | 0.7342 | 0.9196 | 0.9839 | 1.16364503770443 |
| main | HFpEF_BBJ | GCST90274765 | CCL19 | 3 | 181.950528382943 | 74.162491349481 | empirical_F_mean | 0.0366000667703712 | 7154 | 197577 | 0.0681 | 0.118 | 0.3271 | 0.5995 | 0.8204 | 0.9392 | 1.19421853895661 |
| sens | HFpEF_BBJ | GCST90274765 | CCL19 | 18 | 48.5282461050566 | 19.7910913872452 | empirical_F_mean | 0.0590985934566449 | 7154 | 197577 | 0.0864 | 0.1648 | 0.4846 | 0.8026 | 0.9551 | 0.9938 | 1.1494551755534 |
| main | HFpEF_BBJ | GCST90274765 | CCL19 | 3 | 181.950528382943 | 74.162491349481 | empirical_F_min | 0.0150266805580738 | 7154 | 197577 | 0.0486 | 0.0717 | 0.1608 | 0.2936 | 0.4534 | 0.613 | 1.32311385889926 |
| sens | HFpEF_BBJ | GCST90274765 | CCL19 | 18 | 48.5282461050566 | 19.7910913872452 | empirical_F_min | 0.0241489079369082 | 7154 | 197577 | 0.0572 | 0.0917 | 0.2321 | 0.4351 | 0.6467 | 0.813 | 1.24526205002243 |
| main | HFpEF_BBJ | GCST90274765 | CCL19 | 3 | 181.950528382943 | 74.162491349481 | scenario_1% | 0.01 | 7154 | 197577 | 0.0432 | 0.06 | 0.1211 | 0.2107 | 0.324 | 0.4495 | 1.41401339381371 |
| sens | HFpEF_BBJ | GCST90274765 | CCL19 | 18 | 48.5282461050566 | 19.7910913872452 | scenario_1% | 0.01 | 7154 | 197577 | 0.0432 | 0.06 | 0.1211 | 0.2107 | 0.324 | 0.4495 | 1.41401339381371 |
| main | HFpEF_BBJ | GCST90274765 | CCL19 | 3 | 181.950528382943 | 74.162491349481 | scenario_2% | 0.02 | 7154 | 197577 | 0.0534 | 0.0827 | 0.1998 | 0.3726 | 0.566 | 0.7365 | 1.273273756437 |
| sens | HFpEF_BBJ | GCST90274765 | CCL19 | 18 | 48.5282461050566 | 19.7910913872452 | scenario_2% | 0.02 | 7154 | 197577 | 0.0534 | 0.0827 | 0.1998 | 0.3726 | 0.566 | 0.7365 | 1.273273756437 |
| main | HFpEF_BBJ | GCST90274765 | CCL19 | 3 | 181.950528382943 | 74.162491349481 | scenario_5% | 0.05 | 7154 | 197577 | 0.0791 | 0.146 | 0.4236 | 0.7342 | 0.9196 | 0.9839 | 1.16364503770443 |
| sens | HFpEF_BBJ | GCST90274765 | CCL19 | 18 | 48.5282461050566 | 19.7910913872452 | scenario_5% | 0.05 | 7154 | 197577 | 0.0791 | 0.146 | 0.4236 | 0.7342 | 0.9196 | 0.9839 | 1.16364503770443 |
| main | HFpEF_BBJ | GCST90274821 | CCL2 | 4 | 135.007918059032 | 33.3728402366864 | empirical_F_mean | 0.0363241665850025 | 7154 | 197577 | 0.0679 | 0.1175 | 0.325 | 0.5962 | 0.8175 | 0.9376 | 1.19503422846723 |
| sens | HFpEF_BBJ | GCST90274821 | CCL2 | 18 | 47.1745311374018 | 19.598030551698 | empirical_F_mean | 0.0574552765910048 | 7154 | 197577 | 0.0851 | 0.1614 | 0.4739 | 0.7915 | 0.95 | 0.9926 | 1.15175190928824 |
| main | HFpEF_BBJ | GCST90274821 | CCL2 | 4 | 135.007918059032 | 33.3728402366864 | empirical_F_min | 0.0090408391573406 | 7154 | 197577 | 0.0421 | 0.0577 | 0.1134 | 0.1947 | 0.2979 | 0.4141 | 1.4411441314092 |
| sens | HFpEF_BBJ | GCST90274821 | CCL2 | 18 | 47.1745311374018 | 19.598030551698 | empirical_F_min | 0.0239136498432211 | 7154 | 197577 | 0.057 | 0.0912 | 0.2303 | 0.4317 | 0.6425 | 0.8092 | 1.24663352584026 |
| main | HFpEF_BBJ | GCST90274821 | CCL2 | 4 | 135.007918059032 | 33.3728402366864 | scenario_1% | 0.01 | 7154 | 197577 | 0.0432 | 0.06 | 0.1211 | 0.2107 | 0.324 | 0.4495 | 1.41401339381371 |
| sens | HFpEF_BBJ | GCST90274821 | CCL2 | 18 | 47.1745311374018 | 19.598030551698 | scenario_1% | 0.01 | 7154 | 197577 | 0.0432 | 0.06 | 0.1211 | 0.2107 | 0.324 | 0.4495 | 1.41401339381371 |
| main | HFpEF_BBJ | GCST90274821 | CCL2 | 4 | 135.007918059032 | 33.3728402366864 | scenario_2% | 0.02 | 7154 | 197577 | 0.0534 | 0.0827 | 0.1998 | 0.3726 | 0.566 | 0.7365 | 1.273273756437 |
| sens | HFpEF_BBJ | GCST90274821 | CCL2 | 18 | 47.1745311374018 | 19.598030551698 | scenario_2% | 0.02 | 7154 | 197577 | 0.0534 | 0.0827 | 0.1998 | 0.3726 | 0.566 | 0.7365 | 1.273273756437 |
| main | HFpEF_BBJ | GCST90274821 | CCL2 | 4 | 135.007918059032 | 33.3728402366864 | scenario_5% | 0.05 | 7154 | 197577 | 0.0791 | 0.146 | 0.4236 | 0.7342 | 0.9196 | 0.9839 | 1.16364503770443 |
| sens | HFpEF_BBJ | GCST90274821 | CCL2 | 18 | 47.1745311374018 | 19.598030551698 | scenario_5% | 0.05 | 7154 | 197577 | 0.0791 | 0.146 | 0.4236 | 0.7342 | 0.9196 | 0.9839 | 1.16364503770443 |
| sens | HFpEF_BBJ | GCST90274766 | CCL20 | 20 | 25.2511629307175 | 19.673517169615 | empirical_F_mean | 0.0342220412892976 | 7154 | 197577 | 0.0661 | 0.1131 | 0.3093 | 0.571 | 0.7944 | 0.9239 | 1.20159412004331 |
| sens | HFpEF_BBJ | GCST90274766 | CCL20 | 20 | 25.2511629307175 | 19.673517169615 | empirical_F_min | 0.0266729292059193 | 7154 | 197577 | 0.0595 | 0.0971 | 0.2517 | 0.4714 | 0.6899 | 0.8495 | 1.23181371379707 |

| analysis | outcome | gcst | gene | n_iv | mean_F | min_F | R2_source | R2_used | case_n | ctrl_n | power_OR1.03 | power_OR1.05 | power_OR1.10 | power_OR1.15 | power_OR1.20 | power_OR1.25 | OR_at_80pct |
|---|---|---|---|---|---|---|---|---|---|---|---|---|---|---|---|---|---|
| sens | HFpEF_BBJ | GCST90274766 | CCL20 | 20 | 25.2511629307175 | 19.673517169615 | scenario_1% | 0.01 | 7154 | 197577 | 0.0432 | 0.06 | 0.1211 | 0.2107 | 0.324 | 0.4495 | 1.41401339381371 |
| sens | HFpEF_BBJ | GCST90274766 | CCL20 | 20 | 25.2511629307175 | 19.673517169615 | scenario_2% | 0.02 | 7154 | 197577 | 0.0534 | 0.0827 | 0.1998 | 0.3726 | 0.566 | 0.7365 | 1.273273756437 |
| sens | HFpEF_BBJ | GCST90274766 | CCL20 | 20 | 25.2511629307175 | 19.673517169615 | scenario_5% | 0.05 | 7154 | 197577 | 0.0791 | 0.146 | 0.4236 | 0.7342 | 0.9196 | 0.9839 | 1.16364503770443 |
| main | HFpEF_BBJ | GCST90274767 | CCL23 | 3 | 383.69513350851 | 29.7904682622269 | empirical_F_mean | 0.0761516682070282 | 7154 | 197577 | 0.0999 | 0.1999 | 0.5875 | 0.8909 | 0.9858 | 0.999 | 1.13041004255417 |
| sens | HFpEF_BBJ | GCST90274767 | CCL23 | 16 | 89.8428158547095 | 19.7771828937802 | empirical_F_mean | 0.0969842327660967 | 7154 | 197577 | 0.116 | 0.2426 | 0.692 | 0.9497 | 0.9968 | 0.9999 | 1.11464735647146 |
| main | HFpEF_BBJ | GCST90274767 | CCL23 | 3 | 383.69513350851 | 29.7904682622269 | empirical_F_min | 0.0060542388119401 | 7154 | 197577 | 0.0385 | 0.05 | 0.0893 | 0.1445 | 0.2147 | 0.2968 | 1.57400656017382 |
| sens | HFpEF_BBJ | GCST90274767 | CCL23 | 16 | 89.8428158547095 | 19.7771828937802 | empirical_F_min | 0.021450630820768 | 7154 | 197577 | 0.0548 | 0.0859 | 0.2111 | 0.3948 | 0.5956 | 0.7658 | 1.2624622007053 |
| main | HFpEF_BBJ | GCST90274767 | CCL23 | 3 | 383.69513350851 | 29.7904682622269 | scenario_1% | 0.01 | 7154 | 197577 | 0.0432 | 0.06 | 0.1211 | 0.2107 | 0.324 | 0.4495 | 1.41401339381371 |
| sens | HFpEF_BBJ | GCST90274767 | CCL23 | 16 | 89.8428158547095 | 19.7771828937802 | scenario_1% | 0.01 | 7154 | 197577 | 0.0432 | 0.06 | 0.1211 | 0.2107 | 0.324 | 0.4495 | 1.41401339381371 |
| main | HFpEF_BBJ | GCST90274767 | CCL23 | 3 | 383.69513350851 | 29.7904682622269 | scenario_2% | 0.02 | 7154 | 197577 | 0.0534 | 0.0827 | 0.1998 | 0.3726 | 0.566 | 0.7365 | 1.273273756437 |
| sens | HFpEF_BBJ | GCST90274767 | CCL23 | 16 | 89.8428158547095 | 19.7771828937802 | scenario_2% | 0.02 | 7154 | 197577 | 0.0534 | 0.0827 | 0.1998 | 0.3726 | 0.566 | 0.7365 | 1.273273756437 |
| main | HFpEF_BBJ | GCST90274767 | CCL23 | 3 | 383.69513350851 | 29.7904682622269 | scenario_5% | 0.05 | 7154 | 197577 | 0.0791 | 0.146 | 0.4236 | 0.7342 | 0.9196 | 0.9839 | 1.16364503770443 |
| sens | HFpEF_BBJ | GCST90274767 | CCL23 | 16 | 89.8428158547095 | 19.7771828937802 | scenario_5% | 0.05 | 7154 | 197577 | 0.0791 | 0.146 | 0.4236 | 0.7342 | 0.9196 | 0.9839 | 1.16364503770443 |
| main | HFpEF_BBJ | GCST90274768 | CCL25 | 4 | 778.881661853397 | 61.9022234989946 | empirical_F_mean | 0.200860706395288 | 7154 | 197577 | 0.1951 | 0.4428 | 0.9433 | 0.9994 | 1 | 1 | 1.07822113795042 |
| sens | HFpEF_BBJ | GCST90274768 | CCL25 | 21 | 166.457852880062 | 19.6788964893437 | empirical_F_mean | 0.234629311637483 | 7154 | 197577 | 0.2205 | 0.5012 | 0.9692 | 0.9999 | 1 | 1 | 1.07215322943088 |
| main | HFpEF_BBJ | GCST90274768 | CCL25 | 4 | 778.881661853397 | 61.9022234989946 | empirical_F_min | 0.0167372266123721 | 7154 | 197577 | 0.0503 | 0.0755 | 0.1742 | 0.3212 | 0.494 | 0.6597 | 1.30316804024643 |
| sens | HFpEF_BBJ | GCST90274768 | CCL25 | 21 | 166.457852880062 | 19.6788964893437 | empirical_F_min | 0.0280142232742448 | 7154 | 197577 | 0.0607 | 0.1 | 0.262 | 0.4901 | 0.7111 | 0.8662 | 1.22548413445216 |
| main | HFpEF_BBJ | GCST90274768 | CCL25 | 4 | 778.881661853397 | 61.9022234989946 | scenario_1% | 0.01 | 7154 | 197577 | 0.0432 | 0.06 | 0.1211 | 0.2107 | 0.324 | 0.4495 | 1.41401339381371 |
| sens | HFpEF_BBJ | GCST90274768 | CCL25 | 21 | 166.457852880062 | 19.6788964893437 | scenario_1% | 0.01 | 7154 | 197577 | 0.0432 | 0.06 | 0.1211 | 0.2107 | 0.324 | 0.4495 | 1.41401339381371 |
| main | HFpEF_BBJ | GCST90274768 | CCL25 | 4 | 778.881661853397 | 61.9022234989946 | scenario_2% | 0.02 | 7154 | 197577 | 0.0534 | 0.0827 | 0.1998 | 0.3726 | 0.566 | 0.7365 | 1.273273756437 |
| sens | HFpEF_BBJ | GCST90274768 | CCL25 | 21 | 166.457852880062 | 19.6788964893437 | scenario_2% | 0.02 | 7154 | 197577 | 0.0534 | 0.0827 | 0.1998 | 0.3726 | 0.566 | 0.7365 | 1.273273756437 |
| main | HFpEF_BBJ | GCST90274768 | CCL25 | 4 | 778.881661853397 | 61.9022234989946 | scenario_5% | 0.05 | 7154 | 197577 | 0.0791 | 0.146 | 0.4236 | 0.7342 | 0.9196 | 0.9839 | 1.16364503770443 |
| sens | HFpEF_BBJ | GCST90274768 | CCL25 | 21 | 166.457852880062 | 19.6788964893437 | scenario_5% | 0.05 | 7154 | 197577 | 0.0791 | 0.146 | 0.4236 | 0.7342 | 0.9196 | 0.9839 | 1.16364503770443 |
| sens | HFpEF_BBJ | GCST90274769 | CCL28 | 11 | 23.2582306154573 | 20.0138504155125 | empirical_F_mean | 0.0173389399745774 | 7154 | 197577 | 0.0509 | 0.0769 | 0.179 | 0.3308 | 0.5079 | 0.6751 | 1.29694955951479 |
| sens | HFpEF_BBJ | GCST90274769 | CCL28 | 11 | 23.2582306154573 | 20.0138504155125 | empirical_F_min | 0.0149235458157082 | 7154 | 197577 | 0.0485 | 0.0715 | 0.16 | 0.292 | 0.4509 | 0.6101 | 1.32443959819884 |
| sens | HFpEF_BBJ | GCST90274769 | CCL28 | 11 | 23.2582306154573 | 20.0138504155125 | scenario_1% | 0.01 | 7154 | 197577 | 0.0432 | 0.06 | 0.1211 | 0.2107 | 0.324 | 0.4495 | 1.41401339381371 |
| sens | HFpEF_BBJ | GCST90274769 | CCL28 | 11 | 23.2582306154573 | 20.0138504155125 | scenario_2% | 0.02 | 7154 | 197577 | 0.0534 | 0.0827 | 0.1998 | 0.3726 | 0.566 | 0.7365 | 1.273273756437 |
| sens | HFpEF_BBJ | GCST90274769 | CCL28 | 11 | 23.2582306154573 | 20.0138504155125 | scenario_5% | 0.05 | 7154 | 197577 | 0.0791 | 0.146 | 0.4236 | 0.7342 | 0.9196 | 0.9839 | 1.16364503770443 |
| main | HFpEF_BBJ | GCST90274825 | CCL3 | 5 | 227.057043210629 | 29.7226886145405 | empirical_F_mean | 0.0758928328686606 | 7154 | 197577 | 0.0997 | 0.1994 | 0.5861 | 0.8899 | 0.9855 | 0.999 | 1.13064782550029 |
| sens | HFpEF_BBJ | GCST90274825 | CCL3 | 14 | 95.2496142951613 | 20.1515797325377 | empirical_F_mean | 0.089935398325433 | 7154 | 197577 | 0.1106 | 0.2282 | 0.6592 | 0.9343 | 0.9946 | 0.9998 | 1.11933601941186 |
| main | HFpEF_BBJ | GCST90274825 | CCL3 | 5 | 227.057043210629 | 29.7226886145405 | empirical_F_min | 0.0100674864450154 | 7154 | 197577 | 0.0433 | 0.0602 | 0.1216 | 0.2119 | 0.3258 | 0.452 | 1.41227781715077 |
| sens | HFpEF_BBJ | GCST90274825 | CCL3 | 14 | 95.2496142951613 | 20.1515797325377 | empirical_F_min | 0.0191241335022022 | 7154 | 197577 | 0.0526 | 0.0808 | 0.193 | 0.359 | 0.5474 | 0.7174 | 1.28045644206398 |
| main | HFpEF_BBJ | GCST90274825 | CCL3 | 5 | 227.057043210629 | 29.7226886145405 | scenario_1% | 0.01 | 7154 | 197577 | 0.0432 | 0.06 | 0.1211 | 0.2107 | 0.324 | 0.4495 | 1.41401339381371 |
| sens | HFpEF_BBJ | GCST90274825 | CCL3 | 14 | 95.2496142951613 | 20.1515797325377 | scenario_1% | 0.01 | 7154 | 197577 | 0.0432 | 0.06 | 0.1211 | 0.2107 | 0.324 | 0.4495 | 1.41401339381371 |
| main | HFpEF_BBJ | GCST90274825 | CCL3 | 5 | 227.057043210629 | 29.7226886145405 | scenario_2% | 0.02 | 7154 | 197577 | 0.0534 | 0.0827 | 0.1998 | 0.3726 | 0.566 | 0.7365 | 1.273273756437 |
| sens | HFpEF_BBJ | GCST90274825 | CCL3 | 14 | 95.2496142951613 | 20.1515797325377 | scenario_2% | 0.02 | 7154 | 197577 | 0.0534 | 0.0827 | 0.1998 | 0.3726 | 0.566 | 0.7365 | 1.273273756437 |
| main | HFpEF_BBJ | GCST90274825 | CCL3 | 5 | 227.057043210629 | 29.7226886145405 | scenario_5% | 0.05 | 7154 | 197577 | 0.0791 | 0.146 | 0.4236 | 0.7342 | 0.9196 | 0.9839 | 1.16364503770443 |
| sens | HFpEF_BBJ | GCST90274825 | CCL3 | 14 | 95.2496142951613 | 20.1515797325377 | scenario_5% | 0.05 | 7154 | 197577 | 0.0791 | 0.146 | 0.4236 | 0.7342 | 0.9196 | 0.9839 | 1.16364503770443 |
| sens | HFpEF_BBJ | GCST90274770 | CCL4 | 14 | 60.5187397926733 | 19.6990054419216 | empirical_F_mean | 0.0572764092445085 | 7154 | 197577 | 0.085 | 0.161 | 0.4727 | 0.7903 | 0.9494 | 0.9924 | 1.15200813646745 |
| sens | HFpEF_BBJ | GCST90274770 | CCL4 | 14 | 60.5187397926733 | 19.6990054419216 | empirical_F_min | 0.018695207656092 | 7154 | 197577 | 0.0522 | 0.0799 | 0.1896 | 0.3523 | 0.5381 | 0.7077 | 1.28417779529198 |
| sens | HFpEF_BBJ | GCST90274770 | CCL4 | 14 | 60.5187397926733 | 19.6990054419216 | scenario_1% | 0.01 | 7154 | 197577 | 0.0432 | 0.06 | 0.1211 | 0.2107 | 0.324 | 0.4495 | 1.41401339381371 |
| sens | HFpEF_BBJ | GCST90274770 | CCL4 | 14 | 60.5187397926733 | 19.6990054419216 | scenario_2% | 0.02 | 7154 | 197577 | 0.0534 | 0.0827 | 0.1998 | 0.3726 | 0.566 | 0.7365 | 1.273273756437 |
| sens | HFpEF_BBJ | GCST90274770 | CCL4 | 14 | 60.5187397926733 | 19.6990054419216 | scenario_5% | 0.05 | 7154 | 197577 | 0.0791 | 0.146 | 0.4236 | 0.7342 | 0.9196 | 0.9839 | 1.16364503770443 |
| main | HFpEF_BBJ | GCST90274823 | CCL7 | 4 | 40.4523528974745 | 31.0852969632658 | empirical_F_mean | 0.0109534563202135 | 7154 | 197577 | 0.0443 | 0.0623 | 0.1286 | 0.2266 | 0.3495 | 0.4835 | 1.39125148961842 |
| sens | HFpEF_BBJ | GCST90274823 | CCL7 | 12 | 27.8363721728563 | 19.8539960201768 | empirical_F_mean | 0.0226314477783808 | 7154 | 197577 | 0.0559 | 0.0884 | 0.2203 | 0.4127 | 0.6186 | 0.7876 | 1.25451847590389 |
| main | HFpEF_BBJ | GCST90274823 | CCL7 | 4 | 40.4523528974745 | 31.0852969632658 | empirical_F_min | 0.0084224391685009 | 7154 | 197577 | 0.0414 | 0.0561 | 0.1085 | 0.1843 | 0.2809 | 0.3906 | 1.46153647347276 |
| sens | HFpEF_BBJ | GCST90274823 | CCL7 | 12 | 27.8363721728563 | 19.8539960201768 | empirical_F_min | 0.0161503735263647 | 7154 | 197577 | 0.0497 | 0.0742 | 0.1696 | 0.3118 | 0.4803 | 0.6442 | 1.30960770317798 |
| main | HFpEF_BBJ | GCST90274823 | CCL7 | 4 | 40.4523528974745 | 31.0852969632658 | scenario_1% | 0.01 | 7154 | 197577 | 0.0432 | 0.06 | 0.1211 | 0.2107 | 0.324 | 0.4495 | 1.41401339381371 |
| sens | HFpEF_BBJ | GCST90274823 | CCL7 | 12 | 27.8363721728563 | 19.8539960201768 | scenario_1% | 0.01 | 7154 | 197577 | 0.0432 | 0.06 | 0.1211 | 0.2107 | 0.324 | 0.4495 | 1.41401339381371 |
| main | HFpEF_BBJ | GCST90274823 | CCL7 | 4 | 40.4523528974745 | 31.0852969632658 | scenario_2% | 0.02 | 7154 | 197577 | 0.0534 | 0.0827 | 0.1998 | 0.3726 | 0.566 | 0.7365 | 1.273273756437 |
| sens | HFpEF_BBJ | GCST90274823 | CCL7 | 12 | 27.8363721728563 | 19.8539960201768 | scenario_2% | 0.02 | 7154 | 197577 | 0.0534 | 0.0827 | 0.1998 | 0.3726 | 0.566 | 0.7365 | 1.273273756437 |
| main | HFpEF_BBJ | GCST90274823 | CCL7 | 4 | 40.4523528974745 | 31.0852969632658 | scenario_5% | 0.05 | 7154 | 197577 | 0.0791 | 0.146 | 0.4236 | 0.7342 | 0.9196 | 0.9839 | 1.16364503770443 |
| sens | HFpEF_BBJ | GCST90274823 | CCL7 | 12 | 27.8363721728563 | 19.8539960201768 | scenario_5% | 0.05 | 7154 | 197577 | 0.0791 | 0.146 | 0.4236 | 0.7342 | 0.9196 | 0.9839 | 1.16364503770443 |
| sens | HFpEF_BBJ | GCST90274822 | CCL8 | 21 | 188.286531614104 | 19.662687893843 | empirical_F_mean | 0.265009465838216 | 7154 | 197577 | 0.2433 | 0.5502 | 0.9826 | 1 | 1 | 1 | 1.06774152298458 |
| sens | HFpEF_BBJ | GCST90274822 | CCL8 | 21 | 188.286531614104 | 19.662687893843 | empirical_F_min | 0.0279911800118348 | 7154 | 197577 | 0.0607 | 0.0999 | 0.2618 | 0.4898 | 0.7108 | 0.866 | 1.22558867006574 |
| sens | HFpEF_BBJ | GCST90274822 | CCL8 | 21 | 188.286531614104 | 19.662687893843 | scenario_1% | 0.01 | 7154 | 197577 | 0.0432 | 0.06 | 0.1211 | 0.2107 | 0.324 | 0.4495 | 1.41401339381371 |
| sens | HFpEF_BBJ | GCST90274822 | CCL8 | 21 | 188.286531614104 | 19.662687893843 | scenario_2% | 0.02 | 7154 | 197577 | 0.0534 | 0.0827 | 0.1998 | 0.3726 | 0.566 | 0.7365 | 1.273273756437 |
| sens | HFpEF_BBJ | GCST90274822 | CCL8 | 21 | 188.286531614104 | 19.662687893843 | scenario_5% | 0.05 | 7154 | 197577 | 0.0791 | 0.146 | 0.4236 | 0.7342 | 0.9196 | 0.9839 | 1.16364503770443 |
| main | HFpEF_BBJ | GCST90274771 | CD244 | 4 | 104.913175143737 | 31.2179390274628 | empirical_F_mean | 0.0282843672144683 | 7154 | 197577 | 0.0609 | 0.1005 | 0.2641 | 0.4938 | 0.7152 | 0.8694 | 1.22426900662478 |
| sens | HFpEF_BBJ | GCST90274771 | CD244 | 15 | 44.0967874057215 | 19.5443555267199 | empirical_F_mean | 0.0447649890632555 | 7154 | 197577 | 0.0749 | 0.1351 | 0.3867 | 0.6867 | 0.8891 | 0.9726 | 1.17383396682511 |
| main | HFpEF_BBJ | GCST90274771 | CD244 | 4 | 104.913175143737 | 31.2179390274628 | empirical_F_min | 0.0084583020196257 | 7154 | 197577 | 0.0414 | 0.0562 | 0.1088 | 0.1849 | 0.2819 | 0.392 | 1.460280790057 |
| sens | HFpEF_BBJ | GCST90274771 | CD244 | 15 | 44.0967874057215 | 19.5443555267199 | empirical_F_min | 0.0198735349896408 | 7154 | 197577 | 0.0533 | 0.0825 | 0.1988 | 0.3706 | 0.5634 | 0.7338 | 1.27427819898634 |

| analysis | outcome | gcst | gene | n_iv | mean_F | min_F | R2_source | R2_used | case_n | ctrl_n | power_OR1.03 | power_OR1.05 | power_OR1.10 | power_OR1.15 | power_OR1.20 | power_OR1.25 | OR_at_80pct |
|---|---|---|---|---|---|---|---|---|---|---|---|---|---|---|---|---|---|
| main | HFpEF_BBJ | GCST90274771 | CD244 | 4 | 104.913175143737 | 31.2179390274628 | scenario_1% | 0.01 | 7154 | 197577 | 0.0432 | 0.06 | 0.1211 | 0.2107 | 0.324 | 0.4495 | 1.41401339381371 |
| sens | HFpEF_BBJ | GCST90274771 | CD244 | 15 | 44.0967874057215 | 19.5443555267199 | scenario_1% | 0.01 | 7154 | 197577 | 0.0432 | 0.06 | 0.1211 | 0.2107 | 0.324 | 0.4495 | 1.41401339381371 |
| main | HFpEF_BBJ | GCST90274771 | CD244 | 4 | 104.913175143737 | 31.2179390274628 | scenario_2% | 0.02 | 7154 | 197577 | 0.0534 | 0.0827 | 0.1998 | 0.3726 | 0.566 | 0.7365 | 1.273273756437 |
| sens | HFpEF_BBJ | GCST90274771 | CD244 | 15 | 44.0967874057215 | 19.5443555267199 | scenario_2% | 0.02 | 7154 | 197577 | 0.0534 | 0.0827 | 0.1998 | 0.3726 | 0.566 | 0.7365 | 1.273273756437 |
| main | HFpEF_BBJ | GCST90274771 | CD244 | 4 | 104.913175143737 | 31.2179390274628 | scenario_5% | 0.05 | 7154 | 197577 | 0.0791 | 0.146 | 0.4236 | 0.7342 | 0.9196 | 0.9839 | 1.16364503770443 |
| sens | HFpEF_BBJ | GCST90274771 | CD244 | 15 | 44.0967874057215 | 19.5443555267199 | scenario_5% | 0.05 | 7154 | 197577 | 0.0791 | 0.146 | 0.4236 | 0.7342 | 0.9196 | 0.9839 | 1.16364503770443 |
| sens | HFpEF_BBJ | GCST90274832 | CD274 | 18 | 27.7394938681552 | 19.7049375371803 | empirical_F_mean | 0.0338292481269218 | 7154 | 197577 | 0.0657 | 0.1122 | 0.3063 | 0.5661 | 0.7898 | 0.9211 | 1.20289263248722 |
| sens | HFpEF_BBJ | GCST90274832 | CD274 | 18 | 27.7394938681552 | 19.7049375371803 | empirical_F_min | 0.0240439242223931 | 7154 | 197577 | 0.0571 | 0.0915 | 0.2313 | 0.4336 | 0.6448 | 0.8113 | 1.245871339486 |
| sens | HFpEF_BBJ | GCST90274832 | CD274 | 18 | 27.7394938681552 | 19.7049375371803 | scenario_1% | 0.01 | 7154 | 197577 | 0.0432 | 0.06 | 0.1211 | 0.2107 | 0.324 | 0.4495 | 1.41401339381371 |
| sens | HFpEF_BBJ | GCST90274832 | CD274 | 18 | 27.7394938681552 | 19.7049375371803 | scenario_2% | 0.02 | 7154 | 197577 | 0.0534 | 0.0827 | 0.1998 | 0.3726 | 0.566 | 0.7365 | 1.273273756437 |
| sens | HFpEF_BBJ | GCST90274832 | CD274 | 18 | 27.7394938681552 | 19.7049375371803 | scenario_5% | 0.05 | 7154 | 197577 | 0.0791 | 0.146 | 0.4236 | 0.7342 | 0.9196 | 0.9839 | 1.16364503770443 |
| sens | HFpEF_BBJ | GCST90274772 | CD40LG | 12 | 128.332603278923 | 19.6230149388864 | empirical_F_mean | 0.103631007492206 | 7154 | 197577 | 0.1211 | 0.2561 | 0.7206 | 0.9611 | 0.998 | 1 | 1.11068980087209 |
| sens | HFpEF_BBJ | GCST90274772 | CD40LG | 12 | 128.332603278923 | 19.6230149388864 | empirical_F_min | 0.0159627302723349 | 7154 | 197577 | 0.0495 | 0.0738 | 0.1682 | 0.3088 | 0.4759 | 0.6391 | 1.31175071891623 |
| sens | HFpEF_BBJ | GCST90274772 | CD40LG | 12 | 128.332603278923 | 19.6230149388864 | scenario_1% | 0.01 | 7154 | 197577 | 0.0432 | 0.06 | 0.1211 | 0.2107 | 0.324 | 0.4495 | 1.41401339381371 |
| sens | HFpEF_BBJ | GCST90274772 | CD40LG | 12 | 128.332603278923 | 19.6230149388864 | scenario_2% | 0.02 | 7154 | 197577 | 0.0534 | 0.0827 | 0.1998 | 0.3726 | 0.566 | 0.7365 | 1.273273756437 |
| sens | HFpEF_BBJ | GCST90274772 | CD40LG | 12 | 128.332603278923 | 19.6230149388864 | scenario_5% | 0.05 | 7154 | 197577 | 0.0791 | 0.146 | 0.4236 | 0.7342 | 0.9196 | 0.9839 | 1.16364503770443 |
| main | HFpEF_BBJ | GCST90274773 | CD5 | 3 | 52.4452010835258 | 34.7742516069789 | empirical_F_mean | 0.0106419687117543 | 7154 | 197577 | 0.0439 | 0.0615 | 0.1262 | 0.2214 | 0.3412 | 0.4725 | 1.39829286189757 |
| sens | HFpEF_BBJ | GCST90274773 | CD5 | 13 | 29.3824664778799 | 19.8276966892132 | empirical_F_mean | 0.0258764424727746 | 7154 | 197577 | 0.0588 | 0.0954 | 0.2455 | 0.4601 | 0.6768 | 0.8387 | 1.23582452215268 |
| main | HFpEF_BBJ | GCST90274773 | CD5 | 3 | 52.4452010835258 | 34.7742516069789 | empirical_F_min | 0.0070646949051573 | 7154 | 197577 | 0.0398 | 0.0527 | 0.0975 | 0.1615 | 0.2431 | 0.3375 | 1.51750321619478 |
| sens | HFpEF_BBJ | GCST90274773 | CD5 | 13 | 29.3824664778799 | 19.8276966892132 | empirical_F_min | 0.0174730929793616 | 7154 | 197577 | 0.051 | 0.0772 | 0.18 | 0.333 | 0.5109 | 0.6784 | 1.29561237406831 |
| main | HFpEF_BBJ | GCST90274773 | CD5 | 3 | 52.4452010835258 | 34.7742516069789 | scenario_1% | 0.01 | 7154 | 197577 | 0.0432 | 0.06 | 0.1211 | 0.2107 | 0.324 | 0.4495 | 1.41401339381371 |
| sens | HFpEF_BBJ | GCST90274773 | CD5 | 13 | 29.3824664778799 | 19.8276966892132 | scenario_1% | 0.01 | 7154 | 197577 | 0.0432 | 0.06 | 0.1211 | 0.2107 | 0.324 | 0.4495 | 1.41401339381371 |
| main | HFpEF_BBJ | GCST90274773 | CD5 | 3 | 52.4452010835258 | 34.7742516069789 | scenario_2% | 0.02 | 7154 | 197577 | 0.0534 | 0.0827 | 0.1998 | 0.3726 | 0.566 | 0.7365 | 1.273273756437 |
| sens | HFpEF_BBJ | GCST90274773 | CD5 | 13 | 29.3824664778799 | 19.8276966892132 | scenario_2% | 0.02 | 7154 | 197577 | 0.0534 | 0.0827 | 0.1998 | 0.3726 | 0.566 | 0.7365 | 1.273273756437 |
| main | HFpEF_BBJ | GCST90274773 | CD5 | 3 | 52.4452010835258 | 34.7742516069789 | scenario_5% | 0.05 | 7154 | 197577 | 0.0791 | 0.146 | 0.4236 | 0.7342 | 0.9196 | 0.9839 | 1.16364503770443 |
| sens | HFpEF_BBJ | GCST90274773 | CD5 | 13 | 29.3824664778799 | 19.8276966892132 | scenario_5% | 0.05 | 7154 | 197577 | 0.0791 | 0.146 | 0.4236 | 0.7342 | 0.9196 | 0.9839 | 1.16364503770443 |
| sens | HFpEF_BBJ | GCST90274774 | CD6 | 9 | 274.5678009111 | 20.4427642632771 | empirical_F_mean | 0.164668579850075 | 7154 | 197577 | 0.1677 | 0.3761 | 0.894 | 0.9969 | 1 | 1 | 1.08676161593801 |
| sens | HFpEF_BBJ | GCST90274774 | CD6 | 9 | 274.5678009111 | 20.4427642632771 | empirical_F_min | 0.0124714856589841 | 7154 | 197577 | 0.0459 | 0.0658 | 0.1406 | 0.2518 | 0.3893 | 0.5347 | 1.36137861664194 |
| sens | HFpEF_BBJ | GCST90274774 | CD6 | 9 | 274.5678009111 | 20.4427642632771 | scenario_1% | 0.01 | 7154 | 197577 | 0.0432 | 0.06 | 0.1211 | 0.2107 | 0.324 | 0.4495 | 1.41401339381371 |
| sens | HFpEF_BBJ | GCST90274774 | CD6 | 9 | 274.5678009111 | 20.4427642632771 | scenario_2% | 0.02 | 7154 | 197577 | 0.0534 | 0.0827 | 0.1998 | 0.3726 | 0.566 | 0.7365 | 1.273273756437 |
| sens | HFpEF_BBJ | GCST90274774 | CD6 | 9 | 274.5678009111 | 20.4427642632771 | scenario_5% | 0.05 | 7154 | 197577 | 0.0791 | 0.146 | 0.4236 | 0.7342 | 0.9196 | 0.9839 | 1.16364503770443 |
| main | HFpEF_BBJ | GCST90274775 | CDCP1 | 5 | 155.06966488374 | 49.4839476813318 | empirical_F_mean | 0.0520819974563312 | 7154 | 197577 | 0.0808 | 0.1503 | 0.4379 | 0.7514 | 0.9295 | 0.987 | 1.16005247334183 |
| sens | HFpEF_BBJ | GCST90274775 | CDCP1 | 21 | 54.6704737325727 | 20.0968814566116 | empirical_F_mean | 0.0776428980698194 | 7154 | 197577 | 0.101 | 0.203 | 0.5958 | 0.8966 | 0.9872 | 0.9992 | 1.12906444611821 |
| main | HFpEF_BBJ | GCST90274775 | CDCP1 | 5 | 155.06966488374 | 49.4839476813318 | empirical_F_min | 0.0167384911611307 | 7154 | 197577 | 0.0503 | 0.0755 | 0.1742 | 0.3212 | 0.4941 | 0.6598 | 1.30315457778697 |
| sens | HFpEF_BBJ | GCST90274775 | CDCP1 | 21 | 54.6704737325727 | 20.0968814566116 | empirical_F_min | 0.0286084421747081 | 7154 | 197577 | 0.0612 | 0.1012 | 0.2666 | 0.4982 | 0.7201 | 0.8731 | 1.22283603928692 |
| main | HFpEF_BBJ | GCST90274775 | CDCP1 | 5 | 155.06966488374 | 49.4839476813318 | scenario_1% | 0.01 | 7154 | 197577 | 0.0432 | 0.06 | 0.1211 | 0.2107 | 0.324 | 0.4495 | 1.41401339381371 |
| sens | HFpEF_BBJ | GCST90274775 | CDCP1 | 21 | 54.6704737325727 | 20.0968814566116 | scenario_1% | 0.01 | 7154 | 197577 | 0.0432 | 0.06 | 0.1211 | 0.2107 | 0.324 | 0.4495 | 1.41401339381371 |
| main | HFpEF_BBJ | GCST90274775 | CDCP1 | 5 | 155.06966488374 | 49.4839476813318 | scenario_2% | 0.02 | 7154 | 197577 | 0.0534 | 0.0827 | 0.1998 | 0.3726 | 0.566 | 0.7365 | 1.273273756437 |
| sens | HFpEF_BBJ | GCST90274775 | CDCP1 | 21 | 54.6704737325727 | 20.0968814566116 | scenario_2% | 0.02 | 7154 | 197577 | 0.0534 | 0.0827 | 0.1998 | 0.3726 | 0.566 | 0.7365 | 1.273273756437 |
| main | HFpEF_BBJ | GCST90274775 | CDCP1 | 5 | 155.06966488374 | 49.4839476813318 | scenario_5% | 0.05 | 7154 | 197577 | 0.0791 | 0.146 | 0.4236 | 0.7342 | 0.9196 | 0.9839 | 1.16364503770443 |
| sens | HFpEF_BBJ | GCST90274775 | CDCP1 | 21 | 54.6704737325727 | 20.0968814566116 | scenario_5% | 0.05 | 7154 | 197577 | 0.0791 | 0.146 | 0.4236 | 0.7342 | 0.9196 | 0.9839 | 1.16364503770443 |
| sens | HFpEF_BBJ | GCST90274776 | CSF1 | 14 | 34.4548857054057 | 19.5915076592314 | empirical_F_mean | 0.0326665000915443 | 7154 | 197577 | 0.0647 | 0.1098 | 0.2975 | 0.5516 | 0.7757 | 0.9121 | 1.20688396739332 |
| sens | HFpEF_BBJ | GCST90274776 | CSF1 | 14 | 34.4548857054057 | 19.5915076592314 | empirical_F_min | 0.0185933231059733 | 7154 | 197577 | 0.0521 | 0.0796 | 0.1888 | 0.3507 | 0.5359 | 0.7053 | 1.28508280232106 |
| sens | HFpEF_BBJ | GCST90274776 | CSF1 | 14 | 34.4548857054057 | 19.5915076592314 | scenario_1% | 0.01 | 7154 | 197577 | 0.0432 | 0.06 | 0.1211 | 0.2107 | 0.324 | 0.4495 | 1.41401339381371 |
| sens | HFpEF_BBJ | GCST90274776 | CSF1 | 14 | 34.4548857054057 | 19.5915076592314 | scenario_2% | 0.02 | 7154 | 197577 | 0.0534 | 0.0827 | 0.1998 | 0.3726 | 0.566 | 0.7365 | 1.273273756437 |
| sens | HFpEF_BBJ | GCST90274776 | CSF1 | 14 | 34.4548857054057 | 19.5915076592314 | scenario_5% | 0.05 | 7154 | 197577 | 0.0791 | 0.146 | 0.4236 | 0.7342 | 0.9196 | 0.9839 | 1.16364503770443 |
| main | HFpEF_BBJ | GCST90274777 | CST5 | 7 | 333.222311188968 | 29.8674959437534 | empirical_F_mean | 0.1548305182719 | 7154 | 197577 | 0.1602 | 0.3574 | 0.8751 | 0.9952 | 1 | 1 | 1.08960344130716 |
| sens | HFpEF_BBJ | GCST90274777 | CST5 | 33 | 88.0127619444111 | 19.5588176949018 | empirical_F_mean | 0.195979665525234 | 7154 | 197577 | 0.1914 | 0.434 | 0.9382 | 0.9992 | 1 | 1 | 1.07922907248737 |
| main | HFpEF_BBJ | GCST90274777 | CST5 | 7 | 333.222311188968 | 29.8674959437534 | empirical_F_min | 0.0141630096370749 | 7154 | 197577 | 0.0477 | 0.0697 | 0.154 | 0.2796 | 0.4322 | 0.5877 | 1.33472080231989 |
| sens | HFpEF_BBJ | GCST90274777 | CST5 | 33 | 88.0127619444111 | 19.5588176949018 | empirical_F_min | 0.0437540867313314 | 7154 | 197577 | 0.074 | 0.133 | 0.3795 | 0.6767 | 0.8821 | 0.9697 | 1.17602330286998 |
| main | HFpEF_BBJ | GCST90274777 | CST5 | 7 | 333.222311188968 | 29.8674959437534 | scenario_1% | 0.01 | 7154 | 197577 | 0.0432 | 0.06 | 0.1211 | 0.2107 | 0.324 | 0.4495 | 1.41401339381371 |
| sens | HFpEF_BBJ | GCST90274777 | CST5 | 33 | 88.0127619444111 | 19.5588176949018 | scenario_1% | 0.01 | 7154 | 197577 | 0.0432 | 0.06 | 0.1211 | 0.2107 | 0.324 | 0.4495 | 1.41401339381371 |
| main | HFpEF_BBJ | GCST90274777 | CST5 | 7 | 333.222311188968 | 29.8674959437534 | scenario_2% | 0.02 | 7154 | 197577 | 0.0534 | 0.0827 | 0.1998 | 0.3726 | 0.566 | 0.7365 | 1.273273756437 |
| sens | HFpEF_BBJ | GCST90274777 | CST5 | 33 | 88.0127619444111 | 19.5588176949018 | scenario_2% | 0.02 | 7154 | 197577 | 0.0534 | 0.0827 | 0.1998 | 0.3726 | 0.566 | 0.7365 | 1.273273756437 |
| main | HFpEF_BBJ | GCST90274777 | CST5 | 7 | 333.222311188968 | 29.8674959437534 | scenario_5% | 0.05 | 7154 | 197577 | 0.0791 | 0.146 | 0.4236 | 0.7342 | 0.9196 | 0.9839 | 1.16364503770443 |
| sens | HFpEF_BBJ | GCST90274777 | CST5 | 33 | 88.0127619444111 | 19.5588176949018 | scenario_5% | 0.05 | 7154 | 197577 | 0.0791 | 0.146 | 0.4236 | 0.7342 | 0.9196 | 0.9839 | 1.16364503770443 |
| main | HFpEF_BBJ | GCST90274778 | CX3CL1 | 3 | 38.7440487403356 | 31.3185322359396 | empirical_F_mean | 0.0078690786217312 | 7154 | 197577 | 0.0407 | 0.0547 | 0.104 | 0.175 | 0.2655 | 0.3692 | 1.48221753262071 |
| sens | HFpEF_BBJ | GCST90274778 | CX3CL1 | 17 | 26.0885914322343 | 19.6253590700421 | empirical_F_mean | 0.0300517273358461 | 7154 | 197577 | 0.0625 | 0.1043 | 0.2776 | 0.5177 | 0.7411 | 0.8885 | 1.21676208454236 |
| main | HFpEF_BBJ | GCST90274778 | CX3CL1 | 3 | 38.7440487403356 | 31.3185322359396 | empirical_F_min | 0.0063641244685377 | 7154 | 197577 | 0.0389 | 0.0508 | 0.0918 | 0.1497 | 0.2234 | 0.3094 | 1.5548940962357 |
| sens | HFpEF_BBJ | GCST90274778 | CX3CL1 | 17 | 26.0885914322343 | 19.6253590700421 | empirical_F_min | 0.0226165657051196 | 7154 | 197577 | 0.0558 | 0.0884 | 0.2202 | 0.4124 | 0.6183 | 0.7873 | 1.25461431089908 |
| main | HFpEF_BBJ | GCST90274778 | CX3CL1 | 3 | 38.7440487403356 | 31.3185322359396 | scenario_1% | 0.01 | 7154 | 197577 | 0.0432 | 0.06 | 0.1211 | 0.2107 | 0.324 | 0.4495 | 1.41401339381371 |
| sens | HFpEF_BBJ | GCST90274778 | CX3CL1 | 17 | 26.0885914322343 | 19.6253590700421 | scenario_1% | 0.01 | 7154 | 197577 | 0.0432 | 0.06 | 0.1211 | 0.2107 | 0.324 | 0.4495 | 1.41401339381371 |

| analysis | outcome | gcst | gene | n_iv | mean_F | min_F | R2_source | R2_used | case_n | ctrl_n | power_OR1.03 | power_OR1.05 | power_OR1.10 | power_OR1.15 | power_OR1.20 | power_OR1.25 | OR_at_80pct |
|---|---|---|---|---|---|---|---|---|---|---|---|---|---|---|---|---|---|
| main | HFpEF_BBJ | GCST90274778 | CX3CL1 | 3 | 38.7440487403356 | 31.3185322359396 | scenario_2% | 0.02 | 7154 | 197577 | 0.0534 | 0.0827 | 0.1998 | 0.3726 | 0.566 | 0.7365 | 1.273273756437 |
| sens | HFpEF_BBJ | GCST90274778 | CX3CL1 | 17 | 26.0885914322343 | 19.6253590700421 | scenario_2% | 0.02 | 7154 | 197577 | 0.0534 | 0.0827 | 0.1998 | 0.3726 | 0.566 | 0.7365 | 1.273273756437 |
| main | HFpEF_BBJ | GCST90274778 | CX3CL1 | 3 | 38.7440487403356 | 31.3185322359396 | scenario_5% | 0.05 | 7154 | 197577 | 0.0791 | 0.146 | 0.4236 | 0.7342 | 0.9196 | 0.9839 | 1.16364503770443 |
| sens | HFpEF_BBJ | GCST90274778 | CX3CL1 | 17 | 26.0885914322343 | 19.6253590700421 | scenario_5% | 0.05 | 7154 | 197577 | 0.0791 | 0.146 | 0.4236 | 0.7342 | 0.9196 | 0.9839 | 1.16364503770443 |
| sens | HFpEF_BBJ | GCST90274779 | CXCL1 | 15 | 56.863512198221 | 19.8594595051379 | empirical_F_mean | 0.0576753367336022 | 7154 | 197577 | 0.0853 | 0.1619 | 0.4753 | 0.793 | 0.9507 | 0.9928 | 1.15143841847211 |
| sens | HFpEF_BBJ | GCST90274779 | CXCL1 | 15 | 56.863512198221 | 19.8594595051379 | empirical_F_min | 0.0201935148172203 | 7154 | 197577 | 0.0536 | 0.0832 | 0.2013 | 0.3756 | 0.5701 | 0.7406 | 1.27175707798812 |
| sens | HFpEF_BBJ | GCST90274779 | CXCL1 | 15 | 56.863512198221 | 19.8594595051379 | scenario_1% | 0.01 | 7154 | 197577 | 0.0432 | 0.06 | 0.1211 | 0.2107 | 0.324 | 0.4495 | 1.41401339381371 |
| sens | HFpEF_BBJ | GCST90274779 | CXCL1 | 15 | 56.863512198221 | 19.8594595051379 | scenario_2% | 0.02 | 7154 | 197577 | 0.0534 | 0.0827 | 0.1998 | 0.3726 | 0.566 | 0.7365 | 1.273273756437 |
| sens | HFpEF_BBJ | GCST90274779 | CXCL1 | 15 | 56.863512198221 | 19.8594595051379 | scenario_5% | 0.05 | 7154 | 197577 | 0.0791 | 0.146 | 0.4236 | 0.7342 | 0.9196 | 0.9839 | 1.16364503770443 |
| sens | HFpEF_BBJ | GCST90274780 | CXCL10 | 14 | 24.1651426494258 | 20.3226456815817 | empirical_F_mean | 0.0229268237256403 | 7154 | 197577 | 0.0561 | 0.0891 | 0.2226 | 0.4171 | 0.6242 | 0.7927 | 1.25263765731022 |
| sens | HFpEF_BBJ | GCST90274780 | CXCL10 | 14 | 24.1651426494258 | 20.3226456815817 | empirical_F_min | 0.0192862538581631 | 7154 | 197577 | 0.0527 | 0.0812 | 0.1942 | 0.3615 | 0.5509 | 0.7211 | 1.27908597348216 |
| sens | HFpEF_BBJ | GCST90274780 | CXCL10 | 14 | 24.1651426494258 | 20.3226456815817 | scenario_1% | 0.01 | 7154 | 197577 | 0.0432 | 0.06 | 0.1211 | 0.2107 | 0.324 | 0.4495 | 1.41401339381371 |
| sens | HFpEF_BBJ | GCST90274780 | CXCL10 | 14 | 24.1651426494258 | 20.3226456815817 | scenario_2% | 0.02 | 7154 | 197577 | 0.0534 | 0.0827 | 0.1998 | 0.3726 | 0.566 | 0.7365 | 1.273273756437 |
| sens | HFpEF_BBJ | GCST90274780 | CXCL10 | 14 | 24.1651426494258 | 20.3226456815817 | scenario_5% | 0.05 | 7154 | 197577 | 0.0791 | 0.146 | 0.4236 | 0.7342 | 0.9196 | 0.9839 | 1.16364503770443 |
| sens | HFpEF_BBJ | GCST90274781 | CXCL11 | 18 | 34.441453854325 | 19.7368986831497 | empirical_F_mean | 0.0419834508750944 | 7154 | 197577 | 0.0726 | 0.1293 | 0.3667 | 0.6588 | 0.8689 | 0.9639 | 1.18006018544589 |
| sens | HFpEF_BBJ | GCST90274781 | CXCL11 | 18 | 34.441453854325 | 19.7368986831497 | empirical_F_min | 0.0240828709688015 | 7154 | 197577 | 0.0572 | 0.0916 | 0.2316 | 0.4342 | 0.6455 | 0.812 | 1.24564479551064 |
| sens | HFpEF_BBJ | GCST90274781 | CXCL11 | 18 | 34.441453854325 | 19.7368986831497 | scenario_1% | 0.01 | 7154 | 197577 | 0.0432 | 0.06 | 0.1211 | 0.2107 | 0.324 | 0.4495 | 1.41401339381371 |
| sens | HFpEF_BBJ | GCST90274781 | CXCL11 | 18 | 34.441453854325 | 19.7368986831497 | scenario_2% | 0.02 | 7154 | 197577 | 0.0534 | 0.0827 | 0.1998 | 0.3726 | 0.566 | 0.7365 | 1.273273756437 |
| sens | HFpEF_BBJ | GCST90274781 | CXCL11 | 18 | 34.441453854325 | 19.7368986831497 | scenario_5% | 0.05 | 7154 | 197577 | 0.0791 | 0.146 | 0.4236 | 0.7342 | 0.9196 | 0.9839 | 1.16364503770443 |
| main | HFpEF_BBJ | GCST90274782 | CXCL5 | 5 | 229.520295385469 | 31.4254355586339 | empirical_F_mean | 0.0767035337499289 | 7154 | 197577 | 0.1003 | 0.2011 | 0.5906 | 0.893 | 0.9863 | 0.9991 | 1.1299072807145 |
| sens | HFpEF_BBJ | GCST90274782 | CXCL5 | 16 | 87.1638990940327 | 19.6788964893437 | empirical_F_mean | 0.0941093839706964 | 7154 | 197577 | 0.1138 | 0.2367 | 0.679 | 0.9438 | 0.996 | 0.9999 | 1.11649321004233 |
| main | HFpEF_BBJ | GCST90274782 | CXCL5 | 5 | 229.520295385469 | 31.4254355586339 | empirical_F_min | 0.0106430027691757 | 7154 | 197577 | 0.0439 | 0.0615 | 0.1262 | 0.2214 | 0.3413 | 0.4725 | 1.39826888918112 |
| sens | HFpEF_BBJ | GCST90274782 | CXCL5 | 16 | 87.1638990940327 | 19.6788964893437 | empirical_F_min | 0.0213441701137103 | 7154 | 197577 | 0.0547 | 0.0857 | 0.2103 | 0.3932 | 0.5935 | 0.7637 | 1.26321402987343 |
| main | HFpEF_BBJ | GCST90274782 | CXCL5 | 5 | 229.520295385469 | 31.4254355586339 | scenario_1% | 0.01 | 7154 | 197577 | 0.0432 | 0.06 | 0.1211 | 0.2107 | 0.324 | 0.4495 | 1.41401339381371 |
| sens | HFpEF_BBJ | GCST90274782 | CXCL5 | 16 | 87.1638990940327 | 19.6788964893437 | scenario_1% | 0.01 | 7154 | 197577 | 0.0432 | 0.06 | 0.1211 | 0.2107 | 0.324 | 0.4495 | 1.41401339381371 |
| main | HFpEF_BBJ | GCST90274782 | CXCL5 | 5 | 229.520295385469 | 31.4254355586339 | scenario_2% | 0.02 | 7154 | 197577 | 0.0534 | 0.0827 | 0.1998 | 0.3726 | 0.566 | 0.7365 | 1.273273756437 |
| sens | HFpEF_BBJ | GCST90274782 | CXCL5 | 16 | 87.1638990940327 | 19.6788964893437 | scenario_2% | 0.02 | 7154 | 197577 | 0.0534 | 0.0827 | 0.1998 | 0.3726 | 0.566 | 0.7365 | 1.273273756437 |
| main | HFpEF_BBJ | GCST90274782 | CXCL5 | 5 | 229.520295385469 | 31.4254355586339 | scenario_5% | 0.05 | 7154 | 197577 | 0.0791 | 0.146 | 0.4236 | 0.7342 | 0.9196 | 0.9839 | 1.16364503770443 |
| sens | HFpEF_BBJ | GCST90274782 | CXCL5 | 16 | 87.1638990940327 | 19.6788964893437 | scenario_5% | 0.05 | 7154 | 197577 | 0.0791 | 0.146 | 0.4236 | 0.7342 | 0.9196 | 0.9839 | 1.16364503770443 |
| sens | HFpEF_BBJ | GCST90274783 | CXCL6 | 11 | 183.352232799632 | 19.5275116257295 | empirical_F_mean | 0.135221383264469 | 7154 | 197577 | 0.1453 | 0.3192 | 0.8281 | 0.9891 | 0.9998 | 1 | 1.09619874017867 |
| sens | HFpEF_BBJ | GCST90274783 | CXCL6 | 11 | 183.352232799632 | 19.5275116257295 | empirical_F_min | 0.014561382047638 | 7154 | 197577 | 0.0481 | 0.0706 | 0.1571 | 0.2861 | 0.442 | 0.5995 | 1.32922092884994 |
| sens | HFpEF_BBJ | GCST90274783 | CXCL6 | 11 | 183.352232799632 | 19.5275116257295 | scenario_1% | 0.01 | 7154 | 197577 | 0.0432 | 0.06 | 0.1211 | 0.2107 | 0.324 | 0.4495 | 1.41401339381371 |
| sens | HFpEF_BBJ | GCST90274783 | CXCL6 | 11 | 183.352232799632 | 19.5275116257295 | scenario_2% | 0.02 | 7154 | 197577 | 0.0534 | 0.0827 | 0.1998 | 0.3726 | 0.566 | 0.7365 | 1.273273756437 |
| sens | HFpEF_BBJ | GCST90274783 | CXCL6 | 11 | 183.352232799632 | 19.5275116257295 | scenario_5% | 0.05 | 7154 | 197577 | 0.0791 | 0.146 | 0.4236 | 0.7342 | 0.9196 | 0.9839 | 1.16364503770443 |
| sens | HFpEF_BBJ | GCST90274817 | CXCL8 | 19 | 24.5411645515154 | 19.6224093159788 | empirical_F_mean | 0.0315983346828528 | 7154 | 197577 | 0.0638 | 0.1075 | 0.2894 | 0.5379 | 0.762 | 0.9031 | 1.21075881013723 |
| sens | HFpEF_BBJ | GCST90274817 | CXCL8 | 19 | 24.5411645515154 | 19.6224093159788 | empirical_F_min | 0.0252735439302018 | 7154 | 197577 | 0.0583 | 0.0941 | 0.2408 | 0.4515 | 0.6665 | 0.8301 | 1.23899764112728 |
| sens | HFpEF_BBJ | GCST90274817 | CXCL8 | 19 | 24.5411645515154 | 19.6224093159788 | scenario_1% | 0.01 | 7154 | 197577 | 0.0432 | 0.06 | 0.1211 | 0.2107 | 0.324 | 0.4495 | 1.41401339381371 |
| sens | HFpEF_BBJ | GCST90274817 | CXCL8 | 19 | 24.5411645515154 | 19.6224093159788 | scenario_2% | 0.02 | 7154 | 197577 | 0.0534 | 0.0827 | 0.1998 | 0.3726 | 0.566 | 0.7365 | 1.273273756437 |
| sens | HFpEF_BBJ | GCST90274817 | CXCL8 | 19 | 24.5411645515154 | 19.6224093159788 | scenario_5% | 0.05 | 7154 | 197577 | 0.0791 | 0.146 | 0.4236 | 0.7342 | 0.9196 | 0.9839 | 1.16364503770443 |
| sens | HFpEF_BBJ | GCST90274784 | CXCL9 | 19 | 21.6671601239202 | 19.5179327244375 | empirical_F_mean | 0.0279033028118703 | 7154 | 197577 | 0.0606 | 0.0997 | 0.2611 | 0.4886 | 0.7094 | 0.8649 | 1.2259892302774 |
| sens | HFpEF_BBJ | GCST90274784 | CXCL9 | 19 | 21.6671601239202 | 19.5179327244375 | empirical_F_min | 0.0251391567603797 | 7154 | 197577 | 0.0581 | 0.0938 | 0.2398 | 0.4495 | 0.6642 | 0.8282 | 1.2397219222502 |
| sens | HFpEF_BBJ | GCST90274784 | CXCL9 | 19 | 21.6671601239202 | 19.5179327244375 | scenario_1% | 0.01 | 7154 | 197577 | 0.0432 | 0.06 | 0.1211 | 0.2107 | 0.324 | 0.4495 | 1.41401339381371 |
| sens | HFpEF_BBJ | GCST90274784 | CXCL9 | 19 | 21.6671601239202 | 19.5179327244375 | scenario_2% | 0.02 | 7154 | 197577 | 0.0534 | 0.0827 | 0.1998 | 0.3726 | 0.566 | 0.7365 | 1.273273756437 |
| sens | HFpEF_BBJ | GCST90274784 | CXCL9 | 19 | 21.6671601239202 | 19.5179327244375 | scenario_5% | 0.05 | 7154 | 197577 | 0.0791 | 0.146 | 0.4236 | 0.7342 | 0.9196 | 0.9839 | 1.16364503770443 |
| main | HFpEF_BBJ | GCST90274785 | DNER | 3 | 158.429574271101 | 75.4076996128278 | empirical_F_mean | 0.0319190739557001 | 7154 | 197577 | 0.0641 | 0.1082 | 0.2918 | 0.5421 | 0.7662 | 0.9059 | 1.20957323195259 |
| sens | HFpEF_BBJ | GCST90274785 | DNER | 16 | 47.3498532607012 | 19.8168574401665 | empirical_F_mean | 0.0512605533865263 | 7154 | 197577 | 0.0802 | 0.1486 | 0.4323 | 0.7447 | 0.9258 | 0.9858 | 1.16144218424944 |
| main | HFpEF_BBJ | GCST90274785 | DNER | 3 | 158.429574271101 | 75.4076996128278 | empirical_F_min | 0.0152776977191219 | 7154 | 197577 | 0.0488 | 0.0723 | 0.1628 | 0.2977 | 0.4595 | 0.6202 | 1.31995087303653 |
| sens | HFpEF_BBJ | GCST90274785 | DNER | 16 | 47.3498532607012 | 19.8168574401665 | empirical_F_min | 0.0214936046255718 | 7154 | 197577 | 0.0548 | 0.086 | 0.2115 | 0.3955 | 0.5965 | 0.7666 | 1.26216046804392 |
| main | HFpEF_BBJ | GCST90274785 | DNER | 3 | 158.429574271101 | 75.4076996128278 | scenario_1% | 0.01 | 7154 | 197577 | 0.0432 | 0.06 | 0.1211 | 0.2107 | 0.324 | 0.4495 | 1.41401339381371 |
| sens | HFpEF_BBJ | GCST90274785 | DNER | 16 | 47.3498532607012 | 19.8168574401665 | scenario_1% | 0.01 | 7154 | 197577 | 0.0432 | 0.06 | 0.1211 | 0.2107 | 0.324 | 0.4495 | 1.41401339381371 |
| main | HFpEF_BBJ | GCST90274785 | DNER | 3 | 158.429574271101 | 75.4076996128278 | scenario_2% | 0.02 | 7154 | 197577 | 0.0534 | 0.0827 | 0.1998 | 0.3726 | 0.566 | 0.7365 | 1.273273756437 |
| sens | HFpEF_BBJ | GCST90274785 | DNER | 16 | 47.3498532607012 | 19.8168574401665 | scenario_2% | 0.02 | 7154 | 197577 | 0.0534 | 0.0827 | 0.1998 | 0.3726 | 0.566 | 0.7365 | 1.273273756437 |
| main | HFpEF_BBJ | GCST90274785 | DNER | 3 | 158.429574271101 | 75.4076996128278 | scenario_5% | 0.05 | 7154 | 197577 | 0.0791 | 0.146 | 0.4236 | 0.7342 | 0.9196 | 0.9839 | 1.16364503770443 |
| sens | HFpEF_BBJ | GCST90274785 | DNER | 16 | 47.3498532607012 | 19.8168574401665 | scenario_5% | 0.05 | 7154 | 197577 | 0.0791 | 0.146 | 0.4236 | 0.7342 | 0.9196 | 0.9839 | 1.16364503770443 |
| sens | HFpEF_BBJ | GCST90274758 | EIF4EBP1 | 12 | 32.5121543635699 | 19.6600213599146 | empirical_F_mean | 0.026424567793629 | 7154 | 197577 | 0.0593 | 0.0966 | 0.2497 | 0.4679 | 0.6859 | 0.8462 | 1.233043105817 |
| sens | HFpEF_BBJ | GCST90274758 | EIF4EBP1 | 12 | 32.5121543635699 | 19.6600213599146 | empirical_F_min | 0.0159927937586258 | 7154 | 197577 | 0.0495 | 0.0739 | 0.1684 | 0.3093 | 0.4766 | 0.64 | 1.31140451139383 |
| sens | HFpEF_BBJ | GCST90274758 | EIF4EBP1 | 12 | 32.5121543635699 | 19.6600213599146 | scenario_1% | 0.01 | 7154 | 197577 | 0.0432 | 0.06 | 0.1211 | 0.2107 | 0.324 | 0.4495 | 1.41401339381371 |
| sens | HFpEF_BBJ | GCST90274758 | EIF4EBP1 | 12 | 32.5121543635699 | 19.6600213599146 | scenario_2% | 0.02 | 7154 | 197577 | 0.0534 | 0.0827 | 0.1998 | 0.3726 | 0.566 | 0.7365 | 1.273273756437 |
| sens | HFpEF_BBJ | GCST90274758 | EIF4EBP1 | 12 | 32.5121543635699 | 19.6600213599146 | scenario_5% | 0.05 | 7154 | 197577 | 0.0791 | 0.146 | 0.4236 | 0.7342 | 0.9196 | 0.9839 | 1.16364503770443 |
| sens | HFpEF_BBJ | GCST90274787 | FGF19 | 13 | 27.2919538702064 | 19.8767361111111 | empirical_F_mean | 0.0240387819023831 | 7154 | 197577 | 0.0571 | 0.0915 | 0.2313 | 0.4335 | 0.6447 | 0.8113 | 1.24590129629405 |
| sens | HFpEF_BBJ | GCST90274787 | FGF19 | 13 | 27.2919538702064 | 19.8767361111111 | empirical_F_min | 0.0175162505806406 | 7154 | 197577 | 0.051 | 0.0773 | 0.1804 | 0.3336 | 0.5119 | 0.6795 | 1.29518585007506 |
| sens | HFpEF_BBJ | GCST90274787 | FGF19 | 13 | 27.2919538702064 | 19.8767361111111 | scenario_1% | 0.01 | 7154 | 197577 | 0.0432 | 0.06 | 0.1211 | 0.2107 | 0.324 | 0.4495 | 1.41401339381371 |

| analysis | outcome | gcst | gene | n_iv | mean_F | min_F | R2_source | R2_used | case_n | ctrl_n | power_OR1.03 | power_OR1.05 | power_OR1.10 | power_OR1.15 | power_OR1.20 | power_OR1.25 | OR_at_80pct |
|---|---|---|---|---|---|---|---|---|---|---|---|---|---|---|---|---|---|
| sens | HFpEF_BBJ | GCST90274787 | FGF19 | 13 | 27.2919538702064 | 19.8767361111111 | scenario_2% | 0.02 | 7154 | 197577 | 0.0534 | 0.0827 | 0.1998 | 0.3726 | 0.566 | 0.7365 | 1.273273756437 |
| sens | HFpEF_BBJ | GCST90274787 | FGF19 | 13 | 27.2919538702064 | 19.8767361111111 | scenario_5% | 0.05 | 7154 | 197577 | 0.0791 | 0.146 | 0.4236 | 0.7342 | 0.9196 | 0.9839 | 1.16364503770443 |
| main | HFpEF_BBJ | GCST90274788 | FGF21 | 4 | 98.5815987359693 | 30.5124716553288 | empirical_F_mean | 0.0265887343876983 | 7154 | 197577 | 0.0594 | 0.0969 | 0.251 | 0.4702 | 0.6886 | 0.8484 | 1.23222837222952 |
| sens | HFpEF_BBJ | GCST90274788 | FGF21 | 16 | 40.7491348249842 | 19.5613260663934 | empirical_F_mean | 0.0441343822500017 | 7154 | 197577 | 0.0744 | 0.1338 | 0.3822 | 0.6805 | 0.8848 | 0.9708 | 1.17519022769608 |
| main | HFpEF_BBJ | GCST90274788 | FGF21 | 4 | 98.5815987359693 | 30.5124716553288 | empirical_F_min | 0.0082675551912763 | 7154 | 197577 | 0.0412 | 0.0557 | 0.1072 | 0.1817 | 0.2766 | 0.3847 | 1.46707225384508 |
| sens | HFpEF_BBJ | GCST90274788 | FGF21 | 16 | 40.7491348249842 | 19.5613260663934 | empirical_F_min | 0.0212168197077043 | 7154 | 197577 | 0.0545 | 0.0854 | 0.2093 | 0.3913 | 0.591 | 0.7613 | 1.26412159217233 |
| main | HFpEF_BBJ | GCST90274788 | FGF21 | 4 | 98.5815987359693 | 30.5124716553288 | scenario_1% | 0.01 | 7154 | 197577 | 0.0432 | 0.06 | 0.1211 | 0.2107 | 0.324 | 0.4495 | 1.41401339381371 |
| sens | HFpEF_BBJ | GCST90274788 | FGF21 | 16 | 40.7491348249842 | 19.5613260663934 | scenario_1% | 0.01 | 7154 | 197577 | 0.0432 | 0.06 | 0.1211 | 0.2107 | 0.324 | 0.4495 | 1.41401339381371 |
| main | HFpEF_BBJ | GCST90274788 | FGF21 | 4 | 98.5815987359693 | 30.5124716553288 | scenario_2% | 0.02 | 7154 | 197577 | 0.0534 | 0.0827 | 0.1998 | 0.3726 | 0.566 | 0.7365 | 1.273273756437 |
| sens | HFpEF_BBJ | GCST90274788 | FGF21 | 16 | 40.7491348249842 | 19.5613260663934 | scenario_2% | 0.02 | 7154 | 197577 | 0.0534 | 0.0827 | 0.1998 | 0.3726 | 0.566 | 0.7365 | 1.273273756437 |
| main | HFpEF_BBJ | GCST90274788 | FGF21 | 4 | 98.5815987359693 | 30.5124716553288 | scenario_5% | 0.05 | 7154 | 197577 | 0.0791 | 0.146 | 0.4236 | 0.7342 | 0.9196 | 0.9839 | 1.16364503770443 |
| sens | HFpEF_BBJ | GCST90274788 | FGF21 | 16 | 40.7491348249842 | 19.5613260663934 | scenario_5% | 0.05 | 7154 | 197577 | 0.0791 | 0.146 | 0.4236 | 0.7342 | 0.9196 | 0.9839 | 1.16364503770443 |
| sens | HFpEF_BBJ | GCST90274789 | FGF23 | 15 | 27.2394258133754 | 19.6020421436004 | empirical_F_mean | 0.0276837698347802 | 7154 | 197577 | 0.0604 | 0.0993 | 0.2595 | 0.4855 | 0.706 | 0.8623 | 1.22699741726004 |
| sens | HFpEF_BBJ | GCST90274789 | FGF23 | 15 | 27.2394258133754 | 19.6020421436004 | empirical_F_min | 0.0199321152586678 | 7154 | 197577 | 0.0533 | 0.0826 | 0.1993 | 0.3716 | 0.5646 | 0.7351 | 1.27381160834277 |
| sens | HFpEF_BBJ | GCST90274789 | FGF23 | 15 | 27.2394258133754 | 19.6020421436004 | scenario_1% | 0.01 | 7154 | 197577 | 0.0432 | 0.06 | 0.1211 | 0.2107 | 0.324 | 0.4495 | 1.41401339381371 |
| sens | HFpEF_BBJ | GCST90274789 | FGF23 | 15 | 27.2394258133754 | 19.6020421436004 | scenario_2% | 0.02 | 7154 | 197577 | 0.0534 | 0.0827 | 0.1998 | 0.3726 | 0.566 | 0.7365 | 1.273273756437 |
| sens | HFpEF_BBJ | GCST90274789 | FGF23 | 15 | 27.2394258133754 | 19.6020421436004 | scenario_5% | 0.05 | 7154 | 197577 | 0.0791 | 0.146 | 0.4236 | 0.7342 | 0.9196 | 0.9839 | 1.16364503770443 |
| main | HFpEF_BBJ | GCST90274790 | FGF5 | 3 | 598.027828072021 | 33.1336513129144 | empirical_F_mean | 0.117030673677629 | 7154 | 197577 | 0.1314 | 0.2831 | 0.7716 | 0.9771 | 0.9993 | 1 | 1.10380045675158 |
| sens | HFpEF_BBJ | GCST90274790 | FGF5 | 16 | 129.911494297835 | 19.5350504049881 | empirical_F_mean | 0.139859795932903 | 7154 | 197577 | 0.1488 | 0.3283 | 0.8404 | 0.991 | 0.9999 | 1 | 1.09450985858383 |
| main | HFpEF_BBJ | GCST90274790 | FGF5 | 3 | 598.027828072021 | 33.1336513129144 | empirical_F_min | 0.0067321404794669 | 7154 | 197577 | 0.0393 | 0.0518 | 0.0948 | 0.1559 | 0.2338 | 0.3242 | 1.53434875443566 |
| sens | HFpEF_BBJ | GCST90274790 | FGF5 | 16 | 129.911494297835 | 19.5350504049881 | empirical_F_min | 0.0211883580530305 | 7154 | 197577 | 0.0545 | 0.0853 | 0.2091 | 0.3909 | 0.5904 | 0.7607 | 1.26432566045064 |
| main | HFpEF_BBJ | GCST90274790 | FGF5 | 3 | 598.027828072021 | 33.1336513129144 | scenario_1% | 0.01 | 7154 | 197577 | 0.0432 | 0.06 | 0.1211 | 0.2107 | 0.324 | 0.4495 | 1.41401339381371 |
| sens | HFpEF_BBJ | GCST90274790 | FGF5 | 16 | 129.911494297835 | 19.5350504049881 | scenario_1% | 0.01 | 7154 | 197577 | 0.0432 | 0.06 | 0.1211 | 0.2107 | 0.324 | 0.4495 | 1.41401339381371 |
| main | HFpEF_BBJ | GCST90274790 | FGF5 | 3 | 598.027828072021 | 33.1336513129144 | scenario_2% | 0.02 | 7154 | 197577 | 0.0534 | 0.0827 | 0.1998 | 0.3726 | 0.566 | 0.7365 | 1.273273756437 |
| sens | HFpEF_BBJ | GCST90274790 | FGF5 | 16 | 129.911494297835 | 19.5350504049881 | scenario_2% | 0.02 | 7154 | 197577 | 0.0534 | 0.0827 | 0.1998 | 0.3726 | 0.566 | 0.7365 | 1.273273756437 |
| main | HFpEF_BBJ | GCST90274790 | FGF5 | 3 | 598.027828072021 | 33.1336513129144 | scenario_5% | 0.05 | 7154 | 197577 | 0.0791 | 0.146 | 0.4236 | 0.7342 | 0.9196 | 0.9839 | 1.16364503770443 |
| sens | HFpEF_BBJ | GCST90274790 | FGF5 | 16 | 129.911494297835 | 19.5350504049881 | scenario_5% | 0.05 | 7154 | 197577 | 0.0791 | 0.146 | 0.4236 | 0.7342 | 0.9196 | 0.9839 | 1.16364503770443 |
| main | HFpEF_BBJ | GCST90274791 | FLT3LG | 5 | 56.4670890623841 | 31.5861426596959 | empirical_F_mean | 0.0190915964184508 | 7154 | 197577 | 0.0525 | 0.0807 | 0.1927 | 0.3585 | 0.5467 | 0.7167 | 1.28073383105361 |
| sens | HFpEF_BBJ | GCST90274791 | FLT3LG | 23 | 29.5203746115616 | 19.7488295184304 | empirical_F_mean | 0.0459958458773447 | 7154 | 197577 | 0.0759 | 0.1376 | 0.3955 | 0.6984 | 0.8971 | 0.9757 | 1.1712722453349 |
| main | HFpEF_BBJ | GCST90274791 | FLT3LG | 5 | 56.4670890623841 | 31.5861426596959 | empirical_F_min | 0.0106973137672923 | 7154 | 197577 | 0.044 | 0.0617 | 0.1266 | 0.2224 | 0.3427 | 0.4745 | 1.39701550806629 |
| sens | HFpEF_BBJ | GCST90274791 | FLT3LG | 23 | 29.5203746115616 | 19.7488295184304 | empirical_F_min | 0.0307911342697886 | 7154 | 197577 | 0.0631 | 0.1058 | 0.2833 | 0.5274 | 0.7513 | 0.8957 | 1.21383090316842 |
| main | HFpEF_BBJ | GCST90274791 | FLT3LG | 5 | 56.4670890623841 | 31.5861426596959 | scenario_1% | 0.01 | 7154 | 197577 | 0.0432 | 0.06 | 0.1211 | 0.2107 | 0.324 | 0.4495 | 1.41401339381371 |
| sens | HFpEF_BBJ | GCST90274791 | FLT3LG | 23 | 29.5203746115616 | 19.7488295184304 | scenario_1% | 0.01 | 7154 | 197577 | 0.0432 | 0.06 | 0.1211 | 0.2107 | 0.324 | 0.4495 | 1.41401339381371 |
| main | HFpEF_BBJ | GCST90274791 | FLT3LG | 5 | 56.4670890623841 | 31.5861426596959 | scenario_2% | 0.02 | 7154 | 197577 | 0.0534 | 0.0827 | 0.1998 | 0.3726 | 0.566 | 0.7365 | 1.273273756437 |
| sens | HFpEF_BBJ | GCST90274791 | FLT3LG | 23 | 29.5203746115616 | 19.7488295184304 | scenario_2% | 0.02 | 7154 | 197577 | 0.0534 | 0.0827 | 0.1998 | 0.3726 | 0.566 | 0.7365 | 1.273273756437 |
| main | HFpEF_BBJ | GCST90274791 | FLT3LG | 5 | 56.4670890623841 | 31.5861426596959 | scenario_5% | 0.05 | 7154 | 197577 | 0.0791 | 0.146 | 0.4236 | 0.7342 | 0.9196 | 0.9839 | 1.16364503770443 |
| sens | HFpEF_BBJ | GCST90274791 | FLT3LG | 23 | 29.5203746115616 | 19.7488295184304 | scenario_5% | 0.05 | 7154 | 197577 | 0.0791 | 0.146 | 0.4236 | 0.7342 | 0.9196 | 0.9839 | 1.16364503770443 |
| main | HFpEF_BBJ | GCST90274792 | GDNF | 3 | 55.3499087627668 | 32.9520155325444 | empirical_F_mean | 0.0112291740787105 | 7154 | 197577 | 0.0446 | 0.0629 | 0.1308 | 0.2312 | 0.3569 | 0.493 | 1.38530491081617 |
| sens | HFpEF_BBJ | GCST90274792 | GDNF | 9 | 32.4172638225851 | 19.6867452863498 | empirical_F_mean | 0.019760710442542 | 7154 | 197577 | 0.0532 | 0.0822 | 0.1979 | 0.3689 | 0.561 | 0.7314 | 1.27518333181774 |
| main | HFpEF_BBJ | GCST90274792 | GDNF | 3 | 55.3499087627668 | 32.9520155325444 | empirical_F_min | 0.0066953178373785 | 7154 | 197577 | 0.0393 | 0.0517 | 0.0945 | 0.1553 | 0.2327 | 0.3227 | 1.53630942972314 |
| sens | HFpEF_BBJ | GCST90274792 | GDNF | 9 | 32.4172638225851 | 19.6867452863498 | empirical_F_min | 0.0120108778498678 | 7154 | 197577 | 0.0454 | 0.0648 | 0.137 | 0.2442 | 0.3774 | 0.5195 | 1.36974769379772 |
| main | HFpEF_BBJ | GCST90274792 | GDNF | 3 | 55.3499087627668 | 32.9520155325444 | scenario_1% | 0.01 | 7154 | 197577 | 0.0432 | 0.06 | 0.1211 | 0.2107 | 0.324 | 0.4495 | 1.41401339381371 |
| sens | HFpEF_BBJ | GCST90274792 | GDNF | 9 | 32.4172638225851 | 19.6867452863498 | scenario_1% | 0.01 | 7154 | 197577 | 0.0432 | 0.06 | 0.1211 | 0.2107 | 0.324 | 0.4495 | 1.41401339381371 |
| main | HFpEF_BBJ | GCST90274792 | GDNF | 3 | 55.3499087627668 | 32.9520155325444 | scenario_2% | 0.02 | 7154 | 197577 | 0.0534 | 0.0827 | 0.1998 | 0.3726 | 0.566 | 0.7365 | 1.273273756437 |
| sens | HFpEF_BBJ | GCST90274792 | GDNF | 9 | 32.4172638225851 | 19.6867452863498 | scenario_2% | 0.02 | 7154 | 197577 | 0.0534 | 0.0827 | 0.1998 | 0.3726 | 0.566 | 0.7365 | 1.273273756437 |
| main | HFpEF_BBJ | GCST90274792 | GDNF | 3 | 55.3499087627668 | 32.9520155325444 | scenario_5% | 0.05 | 7154 | 197577 | 0.0791 | 0.146 | 0.4236 | 0.7342 | 0.9196 | 0.9839 | 1.16364503770443 |
| sens | HFpEF_BBJ | GCST90274792 | GDNF | 9 | 32.4172638225851 | 19.6867452863498 | scenario_5% | 0.05 | 7154 | 197577 | 0.0791 | 0.146 | 0.4236 | 0.7342 | 0.9196 | 0.9839 | 1.16364503770443 |
| sens | HFpEF_BBJ | GCST90274793 | HGF | 15 | 26.1808739329526 | 19.784704 | empirical_F_mean | 0.0266098587860466 | 7154 | 197577 | 0.0595 | 0.097 | 0.2512 | 0.4705 | 0.6889 | 0.8487 | 1.23212413300697 |
| sens | HFpEF_BBJ | GCST90274793 | HGF | 15 | 26.1808739329526 | 19.784704 | empirical_F_min | 0.0201176037987817 | 7154 | 197577 | 0.0535 | 0.083 | 0.2007 | 0.3744 | 0.5685 | 0.739 | 1.27234913796728 |
| sens | HFpEF_BBJ | GCST90274793 | HGF | 15 | 26.1808739329526 | 19.784704 | scenario_1% | 0.01 | 7154 | 197577 | 0.0432 | 0.06 | 0.1211 | 0.2107 | 0.324 | 0.4495 | 1.41401339381371 |
| sens | HFpEF_BBJ | GCST90274793 | HGF | 15 | 26.1808739329526 | 19.784704 | scenario_2% | 0.02 | 7154 | 197577 | 0.0534 | 0.0827 | 0.1998 | 0.3726 | 0.566 | 0.7365 | 1.273273756437 |
| sens | HFpEF_BBJ | GCST90274793 | HGF | 15 | 26.1808739329526 | 19.784704 | scenario_5% | 0.05 | 7154 | 197577 | 0.0791 | 0.146 | 0.4236 | 0.7342 | 0.9196 | 0.9839 | 1.16364503770443 |
| sens | HFpEF_BBJ | GCST90274794 | IFNG | 10 | 21.3364486813874 | 19.5364 | empirical_F_mean | 0.014462117606824 | 7154 | 197577 | 0.048 | 0.0704 | 0.1563 | 0.2844 | 0.4396 | 0.5966 | 1.33056760591195 |
| sens | HFpEF_BBJ | GCST90274794 | IFNG | 10 | 21.3364486813874 | 19.5364 | empirical_F_min | 0.0132436374559602 | 7154 | 197577 | 0.0467 | 0.0676 | 0.1467 | 0.2645 | 0.4091 | 0.5595 | 1.34848422042777 |
| sens | HFpEF_BBJ | GCST90274794 | IFNG | 10 | 21.3364486813874 | 19.5364 | scenario_1% | 0.01 | 7154 | 197577 | 0.0432 | 0.06 | 0.1211 | 0.2107 | 0.324 | 0.4495 | 1.41401339381371 |
| sens | HFpEF_BBJ | GCST90274794 | IFNG | 10 | 21.3364486813874 | 19.5364 | scenario_2% | 0.02 | 7154 | 197577 | 0.0534 | 0.0827 | 0.1998 | 0.3726 | 0.566 | 0.7365 | 1.273273756437 |
| sens | HFpEF_BBJ | GCST90274794 | IFNG | 10 | 21.3364486813874 | 19.5364 | scenario_5% | 0.05 | 7154 | 197577 | 0.0791 | 0.146 | 0.4236 | 0.7342 | 0.9196 | 0.9839 | 1.16364503770443 |
| sens | HFpEF_BBJ | GCST90274795 | IL10 | 13 | 23.582146357157 | 19.9132613852785 | empirical_F_mean | 0.0207764017442528 | 7154 | 197577 | 0.0541 | 0.0844 | 0.2059 | 0.3846 | 0.5821 | 0.7525 | 1.26733119697262 |
| sens | HFpEF_BBJ | GCST90274795 | IL10 | 13 | 23.582146357157 | 19.9132613852785 | empirical_F_min | 0.0175483948028794 | 7154 | 197577 | 0.0511 | 0.0773 | 0.1806 | 0.3342 | 0.5126 | 0.6803 | 1.29486931639754 |
| sens | HFpEF_BBJ | GCST90274795 | IL10 | 13 | 23.582146357157 | 19.9132613852785 | scenario_1% | 0.01 | 7154 | 197577 | 0.0432 | 0.06 | 0.1211 | 0.2107 | 0.324 | 0.4495 | 1.41401339381371 |
| sens | HFpEF_BBJ | GCST90274795 | IL10 | 13 | 23.582146357157 | 19.9132613852785 | scenario_2% | 0.02 | 7154 | 197577 | 0.0534 | 0.0827 | 0.1998 | 0.3726 | 0.566 | 0.7365 | 1.273273756437 |
| sens | HFpEF_BBJ | GCST90274795 | IL10 | 13 | 23.582146357157 | 19.9132613852785 | scenario_5% | 0.05 | 7154 | 197577 | 0.0791 | 0.146 | 0.4236 | 0.7342 | 0.9196 | 0.9839 | 1.16364503770443 |

| analysis | outcome | gcst | gene | n_iv | mean_F | min_F | R2_source | R2_used | case_n | ctrl_n | power_OR1.03 | power_OR1.05 | power_OR1.10 | power_OR1.15 | power_OR1.20 | power_OR1.25 | OR_at_80pct |
|---|---|---|---|---|---|---|---|---|---|---|---|---|---|---|---|---|---|
| sens | HFpEF_BBJ | GCST90274796 | IL10RA | 11 | 20.8817233272793 | 19.5275116257295 | empirical_F_mean | 0.0155697687345295 | 7154 | 197577 | 0.0491 | 0.0729 | 0.1651 | 0.3024 | 0.4665 | 0.6283 | 1.31637986531844 |
| sens | HFpEF_BBJ | GCST90274796 | IL10RA | 11 | 20.8817233272793 | 19.5275116257295 | empirical_F_min | 0.014561382047638 | 7154 | 197577 | 0.0481 | 0.0706 | 0.1571 | 0.2861 | 0.442 | 0.5995 | 1.32922092884994 |
| sens | HFpEF_BBJ | GCST90274796 | IL10RA | 11 | 20.8817233272793 | 19.5275116257295 | scenario_1% | 0.01 | 7154 | 197577 | 0.0432 | 0.06 | 0.1211 | 0.2107 | 0.324 | 0.4495 | 1.41401339381371 |
| sens | HFpEF_BBJ | GCST90274796 | IL10RA | 11 | 20.8817233272793 | 19.5275116257295 | scenario_2% | 0.02 | 7154 | 197577 | 0.0534 | 0.0827 | 0.1998 | 0.3726 | 0.566 | 0.7365 | 1.273273756437 |
| sens | HFpEF_BBJ | GCST90274796 | IL10RA | 11 | 20.8817233272793 | 19.5275116257295 | scenario_5% | 0.05 | 7154 | 197577 | 0.0791 | 0.146 | 0.4236 | 0.7342 | 0.9196 | 0.9839 | 1.16364503770443 |
| sens | HFpEF_BBJ | GCST90274797 | IL10RB | 13 | 132.773339768866 | 20.2833470507545 | empirical_F_mean | 0.116117035728854 | 7154 | 197577 | 0.1307 | 0.2812 | 0.7684 | 0.9762 | 0.9992 | 1 | 1.10423052052062 |
| sens | HFpEF_BBJ | GCST90274797 | IL10RB | 13 | 132.773339768866 | 20.2833470507545 | empirical_F_min | 0.0178740812833238 | 7154 | 197577 | 0.0514 | 0.0781 | 0.1832 | 0.3393 | 0.52 | 0.6883 | 1.29171621287902 |
| sens | HFpEF_BBJ | GCST90274797 | IL10RB | 13 | 132.773339768866 | 20.2833470507545 | scenario_1% | 0.01 | 7154 | 197577 | 0.0432 | 0.06 | 0.1211 | 0.2107 | 0.324 | 0.4495 | 1.41401339381371 |
| sens | HFpEF_BBJ | GCST90274797 | IL10RB | 13 | 132.773339768866 | 20.2833470507545 | scenario_2% | 0.02 | 7154 | 197577 | 0.0534 | 0.0827 | 0.1998 | 0.3726 | 0.566 | 0.7365 | 1.273273756437 |
| sens | HFpEF_BBJ | GCST90274797 | IL10RB | 13 | 132.773339768866 | 20.2833470507545 | scenario_5% | 0.05 | 7154 | 197577 | 0.0791 | 0.146 | 0.4236 | 0.7342 | 0.9196 | 0.9839 | 1.16364503770443 |
| main | HFpEF_BBJ | GCST90274798 | IL12B | 10 | 250.04036141717 | 31.6832529843894 | empirical_F_mean | 0.166893397284586 | 7154 | 197577 | 0.1693 | 0.3803 | 0.8979 | 0.9972 | 1 | 1 | 1.08615512869904 |
| sens | HFpEF_BBJ | GCST90274798 | IL12B | 24 | 117.843977200557 | 19.7698298700884 | empirical_F_mean | 0.190456913699274 | 7154 | 197577 | 0.1872 | 0.424 | 0.9319 | 0.999 | 1 | 1 | 1.08041756010332 |
| main | HFpEF_BBJ | GCST90274798 | IL12B | 10 | 250.04036141717 | 31.6832529843894 | empirical_F_min | 0.0214602632970907 | 7154 | 197577 | 0.0548 | 0.0859 | 0.2112 | 0.395 | 0.5958 | 0.766 | 1.26239448096435 |
| sens | HFpEF_BBJ | GCST90274798 | IL12B | 24 | 117.843977200557 | 19.7698298700884 | empirical_F_min | 0.0321639994627207 | 7154 | 197577 | 0.0643 | 0.1087 | 0.2937 | 0.5452 | 0.7693 | 0.908 | 1.2086808259514 |
| main | HFpEF_BBJ | GCST90274798 | IL12B | 10 | 250.04036141717 | 31.6832529843894 | scenario_1% | 0.01 | 7154 | 197577 | 0.0432 | 0.06 | 0.1211 | 0.2107 | 0.324 | 0.4495 | 1.41401339381371 |
| sens | HFpEF_BBJ | GCST90274798 | IL12B | 24 | 117.843977200557 | 19.7698298700884 | scenario_1% | 0.01 | 7154 | 197577 | 0.0432 | 0.06 | 0.1211 | 0.2107 | 0.324 | 0.4495 | 1.41401339381371 |
| main | HFpEF_BBJ | GCST90274798 | IL12B | 10 | 250.04036141717 | 31.6832529843894 | scenario_2% | 0.02 | 7154 | 197577 | 0.0534 | 0.0827 | 0.1998 | 0.3726 | 0.566 | 0.7365 | 1.273273756437 |
| sens | HFpEF_BBJ | GCST90274798 | IL12B | 24 | 117.843977200557 | 19.7698298700884 | scenario_2% | 0.02 | 7154 | 197577 | 0.0534 | 0.0827 | 0.1998 | 0.3726 | 0.566 | 0.7365 | 1.273273756437 |
| main | HFpEF_BBJ | GCST90274798 | IL12B | 10 | 250.04036141717 | 31.6832529843894 | scenario_5% | 0.05 | 7154 | 197577 | 0.0791 | 0.146 | 0.4236 | 0.7342 | 0.9196 | 0.9839 | 1.16364503770443 |
| sens | HFpEF_BBJ | GCST90274798 | IL12B | 24 | 117.843977200557 | 19.7698298700884 | scenario_5% | 0.05 | 7154 | 197577 | 0.0791 | 0.146 | 0.4236 | 0.7342 | 0.9196 | 0.9839 | 1.16364503770443 |
| sens | HFpEF_BBJ | GCST90274799 | IL13 | 17 | 22.00761093107 | 19.6500334150145 | empirical_F_mean | 0.0253578143440161 | 7154 | 197577 | 0.0583 | 0.0943 | 0.2415 | 0.4527 | 0.668 | 0.8314 | 1.23854668200662 |
| sens | HFpEF_BBJ | GCST90274799 | IL13 | 17 | 22.00761093107 | 19.6500334150145 | empirical_F_min | 0.0226449629226944 | 7154 | 197577 | 0.0559 | 0.0885 | 0.2204 | 0.4129 | 0.6189 | 0.7878 | 1.2544315335939 |
| sens | HFpEF_BBJ | GCST90274799 | IL13 | 17 | 22.00761093107 | 19.6500334150145 | scenario_1% | 0.01 | 7154 | 197577 | 0.0432 | 0.06 | 0.1211 | 0.2107 | 0.324 | 0.4495 | 1.41401339381371 |
| sens | HFpEF_BBJ | GCST90274799 | IL13 | 17 | 22.00761093107 | 19.6500334150145 | scenario_2% | 0.02 | 7154 | 197577 | 0.0534 | 0.0827 | 0.1998 | 0.3726 | 0.566 | 0.7365 | 1.273273756437 |
| sens | HFpEF_BBJ | GCST90274799 | IL13 | 17 | 22.00761093107 | 19.6500334150145 | scenario_5% | 0.05 | 7154 | 197577 | 0.0791 | 0.146 | 0.4236 | 0.7342 | 0.9196 | 0.9839 | 1.16364503770443 |
| sens | HFpEF_BBJ | GCST90274800 | IL15RA | 12 | 90.5932166026298 | 20.1390413046792 | empirical_F_mean | 0.0733419978100652 | 7154 | 197577 | 0.0977 | 0.1942 | 0.5716 | 0.8794 | 0.9827 | 0.9987 | 1.13306140067836 |
| sens | HFpEF_BBJ | GCST90274800 | IL15RA | 12 | 90.5932166026298 | 20.1390413046792 | empirical_F_min | 0.0163819290869955 | 7154 | 197577 | 0.0499 | 0.0747 | 0.1714 | 0.3155 | 0.4858 | 0.6504 | 1.30702053640377 |
| sens | HFpEF_BBJ | GCST90274800 | IL15RA | 12 | 90.5932166026298 | 20.1390413046792 | scenario_1% | 0.01 | 7154 | 197577 | 0.0432 | 0.06 | 0.1211 | 0.2107 | 0.324 | 0.4495 | 1.41401339381371 |
| sens | HFpEF_BBJ | GCST90274800 | IL15RA | 12 | 90.5932166026298 | 20.1390413046792 | scenario_2% | 0.02 | 7154 | 197577 | 0.0534 | 0.0827 | 0.1998 | 0.3726 | 0.566 | 0.7365 | 1.273273756437 |
| sens | HFpEF_BBJ | GCST90274800 | IL15RA | 12 | 90.5932166026298 | 20.1390413046792 | scenario_5% | 0.05 | 7154 | 197577 | 0.0791 | 0.146 | 0.4236 | 0.7342 | 0.9196 | 0.9839 | 1.16364503770443 |
| sens | HFpEF_BBJ | GCST90274801 | IL17A | 11 | 22.089498329826 | 19.6122448979592 | empirical_F_mean | 0.0164689580916255 | 7154 | 197577 | 0.05 | 0.0749 | 0.1721 | 0.3169 | 0.4878 | 0.6527 | 1.30606407692097 |
| sens | HFpEF_BBJ | GCST90274801 | IL17A | 11 | 22.089498329826 | 19.6122448979592 | empirical_F_min | 0.0146244824156198 | 7154 | 197577 | 0.0482 | 0.0708 | 0.1576 | 0.2871 | 0.4436 | 0.6014 | 1.32837343290328 |
| sens | HFpEF_BBJ | GCST90274801 | IL17A | 11 | 22.089498329826 | 19.6122448979592 | scenario_1% | 0.01 | 7154 | 197577 | 0.0432 | 0.06 | 0.1211 | 0.2107 | 0.324 | 0.4495 | 1.41401339381371 |
| sens | HFpEF_BBJ | GCST90274801 | IL17A | 11 | 22.089498329826 | 19.6122448979592 | scenario_2% | 0.02 | 7154 | 197577 | 0.0534 | 0.0827 | 0.1998 | 0.3726 | 0.566 | 0.7365 | 1.273273756437 |
| sens | HFpEF_BBJ | GCST90274801 | IL17A | 11 | 22.089498329826 | 19.6122448979592 | scenario_5% | 0.05 | 7154 | 197577 | 0.0791 | 0.146 | 0.4236 | 0.7342 | 0.9196 | 0.9839 | 1.16364503770443 |
| sens | HFpEF_BBJ | GCST90274802 | IL17C | 20 | 23.159256506805 | 19.7291215006127 | empirical_F_mean | 0.0313914016164781 | 7154 | 197577 | 0.0636 | 0.1071 | 0.2878 | 0.5353 | 0.7593 | 0.9012 | 1.21153413311015 |
| sens | HFpEF_BBJ | GCST90274802 | IL17C | 20 | 23.159256506805 | 19.7291215006127 | empirical_F_min | 0.0267482155320457 | 7154 | 197577 | 0.0596 | 0.0973 | 0.2522 | 0.4725 | 0.6911 | 0.8505 | 1.23144474496872 |
| sens | HFpEF_BBJ | GCST90274802 | IL17C | 20 | 23.159256506805 | 19.7291215006127 | scenario_1% | 0.01 | 7154 | 197577 | 0.0432 | 0.06 | 0.1211 | 0.2107 | 0.324 | 0.4495 | 1.41401339381371 |
| sens | HFpEF_BBJ | GCST90274802 | IL17C | 20 | 23.159256506805 | 19.7291215006127 | scenario_2% | 0.02 | 7154 | 197577 | 0.0534 | 0.0827 | 0.1998 | 0.3726 | 0.566 | 0.7365 | 1.273273756437 |
| sens | HFpEF_BBJ | GCST90274802 | IL17C | 20 | 23.159256506805 | 19.7291215006127 | scenario_5% | 0.05 | 7154 | 197577 | 0.0791 | 0.146 | 0.4236 | 0.7342 | 0.9196 | 0.9839 | 1.16364503770443 |
| sens | HFpEF_BBJ | GCST90274803 | IL18 | 16 | 35.8301061803376 | 19.69140625 | empirical_F_mean | 0.0388196298822183 | 7154 | 197577 | 0.07 | 0.1227 | 0.3435 | 0.6248 | 0.842 | 0.9508 | 1.18799902369133 |
| sens | HFpEF_BBJ | GCST90274803 | IL18 | 16 | 35.8301061803376 | 19.69140625 | empirical_F_min | 0.0213577203673414 | 7154 | 197577 | 0.0547 | 0.0857 | 0.2104 | 0.3934 | 0.5938 | 0.764 | 1.2631179924931 |
| sens | HFpEF_BBJ | GCST90274803 | IL18 | 16 | 35.8301061803376 | 19.69140625 | scenario_1% | 0.01 | 7154 | 197577 | 0.0432 | 0.06 | 0.1211 | 0.2107 | 0.324 | 0.4495 | 1.41401339381371 |
| sens | HFpEF_BBJ | GCST90274803 | IL18 | 16 | 35.8301061803376 | 19.69140625 | scenario_2% | 0.02 | 7154 | 197577 | 0.0534 | 0.0827 | 0.1998 | 0.3726 | 0.566 | 0.7365 | 1.273273756437 |
| sens | HFpEF_BBJ | GCST90274803 | IL18 | 16 | 35.8301061803376 | 19.69140625 | scenario_5% | 0.05 | 7154 | 197577 | 0.0791 | 0.146 | 0.4236 | 0.7342 | 0.9196 | 0.9839 | 1.16364503770443 |
| sens | HFpEF_BBJ | GCST90274804 | IL18R1 | 18 | 146.122583026374 | 19.7258501783591 | empirical_F_mean | 0.176783494005849 | 7154 | 197577 | 0.1768 | 0.3989 | 0.9137 | 0.9982 | 1 | 1 | 1.08360303317419 |
| sens | HFpEF_BBJ | GCST90274804 | IL18R1 | 18 | 146.122583026374 | 19.7258501783591 | empirical_F_min | 0.0240694076623022 | 7154 | 197577 | 0.0572 | 0.0915 | 0.2315 | 0.434 | 0.6453 | 0.8117 | 1.24572304011561 |
| sens | HFpEF_BBJ | GCST90274804 | IL18R1 | 18 | 146.122583026374 | 19.7258501783591 | scenario_1% | 0.01 | 7154 | 197577 | 0.0432 | 0.06 | 0.1211 | 0.2107 | 0.324 | 0.4495 | 1.41401339381371 |
| sens | HFpEF_BBJ | GCST90274804 | IL18R1 | 18 | 146.122583026374 | 19.7258501783591 | scenario_2% | 0.02 | 7154 | 197577 | 0.0534 | 0.0827 | 0.1998 | 0.3726 | 0.566 | 0.7365 | 1.273273756437 |
| sens | HFpEF_BBJ | GCST90274804 | IL18R1 | 18 | 146.122583026374 | 19.7258501783591 | scenario_5% | 0.05 | 7154 | 197577 | 0.0791 | 0.146 | 0.4236 | 0.7342 | 0.9196 | 0.9839 | 1.16364503770443 |
| sens | HFpEF_BBJ | GCST90274805 | IL1A | 14 | 31.3241074044232 | 19.6122448979592 | empirical_F_mean | 0.0297045232138459 | 7154 | 197577 | 0.0622 | 0.1035 | 0.275 | 0.513 | 0.7361 | 0.8849 | 1.21817930228543 |
| sens | HFpEF_BBJ | GCST90274805 | IL1A | 14 | 31.3241074044232 | 19.6122448979592 | empirical_F_min | 0.0186129776198797 | 7154 | 197577 | 0.0521 | 0.0797 | 0.1889 | 0.351 | 0.5363 | 0.7058 | 1.28490757262288 |
| sens | HFpEF_BBJ | GCST90274805 | IL1A | 14 | 31.3241074044232 | 19.6122448979592 | scenario_1% | 0.01 | 7154 | 197577 | 0.0432 | 0.06 | 0.1211 | 0.2107 | 0.324 | 0.4495 | 1.41401339381371 |
| sens | HFpEF_BBJ | GCST90274805 | IL1A | 14 | 31.3241074044232 | 19.6122448979592 | scenario_2% | 0.02 | 7154 | 197577 | 0.0534 | 0.0827 | 0.1998 | 0.3726 | 0.566 | 0.7365 | 1.273273756437 |
| sens | HFpEF_BBJ | GCST90274805 | IL1A | 14 | 31.3241074044232 | 19.6122448979592 | scenario_5% | 0.05 | 7154 | 197577 | 0.0791 | 0.146 | 0.4236 | 0.7342 | 0.9196 | 0.9839 | 1.16364503770443 |
| sens | HFpEF_BBJ | GCST90274806 | IL2 | 13 | 21.9178144700517 | 19.7470828983472 | empirical_F_mean | 0.0193122661854076 | 7154 | 197577 | 0.0528 | 0.0812 | 0.1944 | 0.3619 | 0.5515 | 0.7216 | 1.27886786995264 |
| sens | HFpEF_BBJ | GCST90274806 | IL2 | 13 | 21.9178144700517 | 19.7470828983472 | empirical_F_min | 0.017402147436226 | 7154 | 197577 | 0.0509 | 0.077 | 0.1795 | 0.3318 | 0.5093 | 0.6767 | 1.29631738597802 |
| sens | HFpEF_BBJ | GCST90274806 | IL2 | 13 | 21.9178144700517 | 19.7470828983472 | scenario_1% | 0.01 | 7154 | 197577 | 0.0432 | 0.06 | 0.1211 | 0.2107 | 0.324 | 0.4495 | 1.41401339381371 |
| sens | HFpEF_BBJ | GCST90274806 | IL2 | 13 | 21.9178144700517 | 19.7470828983472 | scenario_2% | 0.02 | 7154 | 197577 | 0.0534 | 0.0827 | 0.1998 | 0.3726 | 0.566 | 0.7365 | 1.273273756437 |
| sens | HFpEF_BBJ | GCST90274806 | IL2 | 13 | 21.9178144700517 | 19.7470828983472 | scenario_5% | 0.05 | 7154 | 197577 | 0.0791 | 0.146 | 0.4236 | 0.7342 | 0.9196 | 0.9839 | 1.16364503770443 |
| sens | HFpEF_BBJ | GCST90274807 | IL20 | 6 | 20.5452375296357 | 20.0198882314267 | empirical_F_mean | 0.0083559428690459 | 7154 | 197577 | 0.0413 | 0.056 | 0.1079 | 0.1832 | 0.279 | 0.3881 | 1.46389044908054 |
| sens | HFpEF_BBJ | GCST90274807 | IL20 | 6 | 20.5452375296357 | 20.0198882314267 | empirical_F_min | 0.0081425682922503 | 7154 | 197577 | 0.0411 | 0.0554 | 0.1062 | 0.1796 | 0.2731 | 0.3798 | 1.4716780286162 |

| analysis | outcome | gcst | gene | n_iv | mean_F | min_F | R2_source | R2_used | case_n | ctrl_n | power_OR1.03 | power_OR1.05 | power_OR1.10 | power_OR1.15 | power_OR1.20 | power_OR1.25 | OR_at_80pct |
|---|---|---|---|---|---|---|---|---|---|---|---|---|---|---|---|---|---|
| sens | HFpEF_BBJ | GCST90274807 | IL20 | 6 | 20.5452375296357 | 20.0198882314267 | scenario_1% | 0.01 | 7154 | 197577 | 0.0432 | 0.06 | 0.1211 | 0.2107 | 0.324 | 0.4495 | 1.41401339381371 |
| sens | HFpEF_BBJ | GCST90274807 | IL20 | 6 | 20.5452375296357 | 20.0198882314267 | scenario_2% | 0.02 | 7154 | 197577 | 0.0534 | 0.0827 | 0.1998 | 0.3726 | 0.566 | 0.7365 | 1.273273756437 |
| sens | HFpEF_BBJ | GCST90274807 | IL20 | 6 | 20.5452375296357 | 20.0198882314267 | scenario_5% | 0.05 | 7154 | 197577 | 0.0791 | 0.146 | 0.4236 | 0.7342 | 0.9196 | 0.9839 | 1.16364503770443 |
| sens | HFpEF_BBJ | GCST90274808 | IL20RA | 10 | 22.606605050202 | 19.5354232166295 | empirical_F_mean | 0.0153217267361532 | 7154 | 197577 | 0.0489 | 0.0724 | 0.1631 | 0.2984 | 0.4606 | 0.6214 | 1.3194051617685 |
| sens | HFpEF_BBJ | GCST90274808 | IL20RA | 10 | 22.606605050202 | 19.5354232166295 | empirical_F_min | 0.0132429761758113 | 7154 | 197577 | 0.0467 | 0.0676 | 0.1467 | 0.2645 | 0.4091 | 0.5594 | 1.34849470898658 |
| sens | HFpEF_BBJ | GCST90274808 | IL20RA | 10 | 22.606605050202 | 19.5354232166295 | scenario_1% | 0.01 | 7154 | 197577 | 0.0432 | 0.06 | 0.1211 | 0.2107 | 0.324 | 0.4495 | 1.41401339381371 |
| sens | HFpEF_BBJ | GCST90274808 | IL20RA | 10 | 22.606605050202 | 19.5354232166295 | scenario_2% | 0.02 | 7154 | 197577 | 0.0534 | 0.0827 | 0.1998 | 0.3726 | 0.566 | 0.7365 | 1.273273756437 |
| sens | HFpEF_BBJ | GCST90274808 | IL20RA | 10 | 22.606605050202 | 19.5354232166295 | scenario_5% | 0.05 | 7154 | 197577 | 0.0791 | 0.146 | 0.4236 | 0.7342 | 0.9196 | 0.9839 | 1.16364503770443 |
| sens | HFpEF_BBJ | GCST90274809 | IL22RA1 | 10 | 21.4045925318365 | 19.9019935903478 | empirical_F_mean | 0.0145082393677941 | 7154 | 197577 | 0.048 | 0.0705 | 0.1567 | 0.2852 | 0.4407 | 0.598 | 1.32994024106756 |
| sens | HFpEF_BBJ | GCST90274809 | IL22RA1 | 10 | 21.4045925318365 | 19.9019935903478 | empirical_F_min | 0.0134911373455404 | 7154 | 197577 | 0.047 | 0.0682 | 0.1487 | 0.2686 | 0.4154 | 0.5672 | 1.34462104733167 |
| sens | HFpEF_BBJ | GCST90274809 | IL22RA1 | 10 | 21.4045925318365 | 19.9019935903478 | scenario_1% | 0.01 | 7154 | 197577 | 0.0432 | 0.06 | 0.1211 | 0.2107 | 0.324 | 0.4495 | 1.41401339381371 |
| sens | HFpEF_BBJ | GCST90274809 | IL22RA1 | 10 | 21.4045925318365 | 19.9019935903478 | scenario_2% | 0.02 | 7154 | 197577 | 0.0534 | 0.0827 | 0.1998 | 0.3726 | 0.566 | 0.7365 | 1.273273756437 |
| sens | HFpEF_BBJ | GCST90274809 | IL22RA1 | 10 | 21.4045925318365 | 19.9019935903478 | scenario_5% | 0.05 | 7154 | 197577 | 0.0791 | 0.146 | 0.4236 | 0.7342 | 0.9196 | 0.9839 | 1.16364503770443 |
| sens | HFpEF_BBJ | GCST90274810 | IL24 | 8 | 21.9751637510127 | 19.8286851211073 | empirical_F_mean | 0.011915521617525 | 7154 | 197577 | 0.0453 | 0.0645 | 0.1363 | 0.2426 | 0.3749 | 0.5164 | 1.3715500830661 |
| sens | HFpEF_BBJ | GCST90274810 | IL24 | 8 | 21.9751637510127 | 19.8286851211073 | empirical_F_min | 0.0107532079144096 | 7154 | 197577 | 0.0441 | 0.0618 | 0.127 | 0.2233 | 0.3442 | 0.4764 | 1.395737196139 |
| sens | HFpEF_BBJ | GCST90274810 | IL24 | 8 | 21.9751637510127 | 19.8286851211073 | scenario_1% | 0.01 | 7154 | 197577 | 0.0432 | 0.06 | 0.1211 | 0.2107 | 0.324 | 0.4495 | 1.41401339381371 |
| sens | HFpEF_BBJ | GCST90274810 | IL24 | 8 | 21.9751637510127 | 19.8286851211073 | scenario_2% | 0.02 | 7154 | 197577 | 0.0534 | 0.0827 | 0.1998 | 0.3726 | 0.566 | 0.7365 | 1.273273756437 |
| sens | HFpEF_BBJ | GCST90274810 | IL24 | 8 | 21.9751637510127 | 19.8286851211073 | scenario_5% | 0.05 | 7154 | 197577 | 0.0791 | 0.146 | 0.4236 | 0.7342 | 0.9196 | 0.9839 | 1.16364503770443 |
| sens | HFpEF_BBJ | GCST90274811 | IL2RB | 7 | 21.7853634201025 | 19.812175094518 | empirical_F_mean | 0.0103361639189095 | 7154 | 197577 | 0.0436 | 0.0608 | 0.1237 | 0.2163 | 0.333 | 0.4616 | 1.40556686943939 |
| sens | HFpEF_BBJ | GCST90274811 | IL2RB | 7 | 21.7853634201025 | 19.812175094518 | empirical_F_min | 0.0094012331512577 | 7154 | 197577 | 0.0425 | 0.0585 | 0.1163 | 0.2007 | 0.3077 | 0.4275 | 1.43037293901092 |
| sens | HFpEF_BBJ | GCST90274811 | IL2RB | 7 | 21.7853634201025 | 19.812175094518 | scenario_1% | 0.01 | 7154 | 197577 | 0.0432 | 0.06 | 0.1211 | 0.2107 | 0.324 | 0.4495 | 1.41401339381371 |
| sens | HFpEF_BBJ | GCST90274811 | IL2RB | 7 | 21.7853634201025 | 19.812175094518 | scenario_2% | 0.02 | 7154 | 197577 | 0.0534 | 0.0827 | 0.1998 | 0.3726 | 0.566 | 0.7365 | 1.273273756437 |
| sens | HFpEF_BBJ | GCST90274811 | IL2RB | 7 | 21.7853634201025 | 19.812175094518 | scenario_5% | 0.05 | 7154 | 197577 | 0.0791 | 0.146 | 0.4236 | 0.7342 | 0.9196 | 0.9839 | 1.16364503770443 |
| sens | HFpEF_BBJ | GCST90274812 | IL33 | 15 | 21.3492175758335 | 19.5175861348492 | empirical_F_mean | 0.0217061400035186 | 7154 | 197577 | 0.055 | 0.0864 | 0.2131 | 0.3987 | 0.6007 | 0.7707 | 1.26068276321907 |
| sens | HFpEF_BBJ | GCST90274812 | IL33 | 15 | 21.3492175758335 | 19.5175861348492 | empirical_F_min | 0.019846350744137 | 7154 | 197577 | 0.0533 | 0.0824 | 0.1986 | 0.3702 | 0.5628 | 0.7333 | 1.27449550001089 |
| sens | HFpEF_BBJ | GCST90274812 | IL33 | 15 | 21.3492175758335 | 19.5175861348492 | scenario_1% | 0.01 | 7154 | 197577 | 0.0432 | 0.06 | 0.1211 | 0.2107 | 0.324 | 0.4495 | 1.41401339381371 |
| sens | HFpEF_BBJ | GCST90274812 | IL33 | 15 | 21.3492175758335 | 19.5175861348492 | scenario_2% | 0.02 | 7154 | 197577 | 0.0534 | 0.0827 | 0.1998 | 0.3726 | 0.566 | 0.7365 | 1.273273756437 |
| sens | HFpEF_BBJ | GCST90274812 | IL33 | 15 | 21.3492175758335 | 19.5175861348492 | scenario_5% | 0.05 | 7154 | 197577 | 0.0791 | 0.146 | 0.4236 | 0.7342 | 0.9196 | 0.9839 | 1.16364503770443 |
| sens | HFpEF_BBJ | GCST90274813 | IL4 | 13 | 21.1493336411889 | 19.5722240025637 | empirical_F_mean | 0.0186361115933745 | 7154 | 197577 | 0.0521 | 0.0797 | 0.1891 | 0.3513 | 0.5368 | 0.7063 | 1.28470171807333 |
| sens | HFpEF_BBJ | GCST90274813 | IL4 | 13 | 21.1493336411889 | 19.5722240025637 | empirical_F_min | 0.0172482572141921 | 7154 | 197577 | 0.0508 | 0.0767 | 0.1782 | 0.3294 | 0.5058 | 0.6728 | 1.29786332722629 |
| sens | HFpEF_BBJ | GCST90274813 | IL4 | 13 | 21.1493336411889 | 19.5722240025637 | scenario_1% | 0.01 | 7154 | 197577 | 0.0432 | 0.06 | 0.1211 | 0.2107 | 0.324 | 0.4495 | 1.41401339381371 |
| sens | HFpEF_BBJ | GCST90274813 | IL4 | 13 | 21.1493336411889 | 19.5722240025637 | scenario_2% | 0.02 | 7154 | 197577 | 0.0534 | 0.0827 | 0.1998 | 0.3726 | 0.566 | 0.7365 | 1.273273756437 |
| sens | HFpEF_BBJ | GCST90274813 | IL4 | 13 | 21.1493336411889 | 19.5722240025637 | scenario_5% | 0.05 | 7154 | 197577 | 0.0791 | 0.146 | 0.4236 | 0.7342 | 0.9196 | 0.9839 | 1.16364503770443 |
| sens | HFpEF_BBJ | GCST90274814 | IL5 | 12 | 21.7205336753793 | 19.5758501112779 | empirical_F_mean | 0.0176664864641855 | 7154 | 197577 | 0.0512 | 0.0776 | 0.1815 | 0.336 | 0.5153 | 0.6832 | 1.29371474640587 |
| sens | HFpEF_BBJ | GCST90274814 | IL5 | 12 | 21.7205336753793 | 19.5758501112779 | empirical_F_min | 0.0159244140234389 | 7154 | 197577 | 0.0495 | 0.0737 | 0.1679 | 0.3082 | 0.475 | 0.6381 | 1.31219356755386 |
| sens | HFpEF_BBJ | GCST90274814 | IL5 | 12 | 21.7205336753793 | 19.5758501112779 | scenario_1% | 0.01 | 7154 | 197577 | 0.0432 | 0.06 | 0.1211 | 0.2107 | 0.324 | 0.4495 | 1.41401339381371 |
| sens | HFpEF_BBJ | GCST90274814 | IL5 | 12 | 21.7205336753793 | 19.5758501112779 | scenario_2% | 0.02 | 7154 | 197577 | 0.0534 | 0.0827 | 0.1998 | 0.3726 | 0.566 | 0.7365 | 1.273273756437 |
| sens | HFpEF_BBJ | GCST90274814 | IL5 | 12 | 21.7205336753793 | 19.5758501112779 | scenario_5% | 0.05 | 7154 | 197577 | 0.0791 | 0.146 | 0.4236 | 0.7342 | 0.9196 | 0.9839 | 1.16364503770443 |
| sens | HFpEF_BBJ | GCST90274815 | IL6 | 8 | 44.3933669777138 | 20.5424149888722 | empirical_F_mean | 0.0240347510384633 | 7154 | 197577 | 0.0571 | 0.0915 | 0.2312 | 0.4335 | 0.6447 | 0.8112 | 1.2459247856439 |
| sens | HFpEF_BBJ | GCST90274815 | IL6 | 8 | 44.3933669777138 | 20.5424149888722 | empirical_F_min | 0.0111397286845965 | 7154 | 197577 | 0.0445 | 0.0627 | 0.1301 | 0.2297 | 0.3545 | 0.4899 | 1.3872058366922 |
| sens | HFpEF_BBJ | GCST90274815 | IL6 | 8 | 44.3933669777138 | 20.5424149888722 | scenario_1% | 0.01 | 7154 | 197577 | 0.0432 | 0.06 | 0.1211 | 0.2107 | 0.324 | 0.4495 | 1.41401339381371 |
| sens | HFpEF_BBJ | GCST90274815 | IL6 | 8 | 44.3933669777138 | 20.5424149888722 | scenario_2% | 0.02 | 7154 | 197577 | 0.0534 | 0.0827 | 0.1998 | 0.3726 | 0.566 | 0.7365 | 1.273273756437 |
| sens | HFpEF_BBJ | GCST90274815 | IL6 | 8 | 44.3933669777138 | 20.5424149888722 | scenario_5% | 0.05 | 7154 | 197577 | 0.0791 | 0.146 | 0.4236 | 0.7342 | 0.9196 | 0.9839 | 1.16364503770443 |
| sens | HFpEF_BBJ | GCST90274816 | IL7 | 13 | 21.7636307074165 | 19.6410123966942 | empirical_F_mean | 0.0191766118990513 | 7154 | 197577 | 0.0526 | 0.0809 | 0.1934 | 0.3598 | 0.5486 | 0.7186 | 1.28001070392123 |
| sens | HFpEF_BBJ | GCST90274816 | IL7 | 13 | 21.7636307074165 | 19.6410123966942 | empirical_F_min | 0.0173087970987399 | 7154 | 197577 | 0.0508 | 0.0768 | 0.1787 | 0.3303 | 0.5072 | 0.6743 | 1.29725240151337 |
| sens | HFpEF_BBJ | GCST90274816 | IL7 | 13 | 21.7636307074165 | 19.6410123966942 | scenario_1% | 0.01 | 7154 | 197577 | 0.0432 | 0.06 | 0.1211 | 0.2107 | 0.324 | 0.4495 | 1.41401339381371 |
| sens | HFpEF_BBJ | GCST90274816 | IL7 | 13 | 21.7636307074165 | 19.6410123966942 | scenario_2% | 0.02 | 7154 | 197577 | 0.0534 | 0.0827 | 0.1998 | 0.3726 | 0.566 | 0.7365 | 1.273273756437 |
| sens | HFpEF_BBJ | GCST90274816 | IL7 | 13 | 21.7636307074165 | 19.6410123966942 | scenario_5% | 0.05 | 7154 | 197577 | 0.0791 | 0.146 | 0.4236 | 0.7342 | 0.9196 | 0.9839 | 1.16364503770443 |
| main | HFpEF_BBJ | GCST90274833 | KITLG | 9 | 95.0472030673937 | 33.5829750067186 | empirical_F_mean | 0.0576935391039677 | 7154 | 197577 | 0.0853 | 0.1619 | 0.4754 | 0.7932 | 0.9508 | 0.9928 | 1.15141257367425 |
| sens | HFpEF_BBJ | GCST90274833 | KITLG | 35 | 40.4907992862743 | 19.8321777777778 | empirical_F_mean | 0.0959335831901869 | 7154 | 197577 | 0.1152 | 0.2404 | 0.6873 | 0.9476 | 0.9965 | 0.9999 | 1.11531191397969 |
| main | HFpEF_BBJ | GCST90274833 | KITLG | 9 | 95.0472030673937 | 33.5829750067186 | empirical_F_min | 0.0204696811207571 | 7154 | 197577 | 0.0538 | 0.0838 | 0.2035 | 0.3798 | 0.5758 | 0.7463 | 1.26963401967067 |
| sens | HFpEF_BBJ | GCST90274833 | KITLG | 35 | 40.4907992862743 | 19.8321777777778 | empirical_F_min | 0.0470535601176278 | 7154 | 197577 | 0.0767 | 0.1398 | 0.403 | 0.7082 | 0.9036 | 0.9782 | 1.16915716045523 |
| main | HFpEF_BBJ | GCST90274833 | KITLG | 9 | 95.0472030673937 | 33.5829750067186 | scenario_1% | 0.01 | 7154 | 197577 | 0.0432 | 0.06 | 0.1211 | 0.2107 | 0.324 | 0.4495 | 1.41401339381371 |
| sens | HFpEF_BBJ | GCST90274833 | KITLG | 35 | 40.4907992862743 | 19.8321777777778 | scenario_1% | 0.01 | 7154 | 197577 | 0.0432 | 0.06 | 0.1211 | 0.2107 | 0.324 | 0.4495 | 1.41401339381371 |
| main | HFpEF_BBJ | GCST90274833 | KITLG | 9 | 95.0472030673937 | 33.5829750067186 | scenario_2% | 0.02 | 7154 | 197577 | 0.0534 | 0.0827 | 0.1998 | 0.3726 | 0.566 | 0.7365 | 1.273273756437 |
| sens | HFpEF_BBJ | GCST90274833 | KITLG | 35 | 40.4907992862743 | 19.8321777777778 | scenario_2% | 0.02 | 7154 | 197577 | 0.0534 | 0.0827 | 0.1998 | 0.3726 | 0.566 | 0.7365 | 1.273273756437 |
| main | HFpEF_BBJ | GCST90274833 | KITLG | 9 | 95.0472030673937 | 33.5829750067186 | scenario_5% | 0.05 | 7154 | 197577 | 0.0791 | 0.146 | 0.4236 | 0.7342 | 0.9196 | 0.9839 | 1.16364503770443 |
| sens | HFpEF_BBJ | GCST90274833 | KITLG | 35 | 40.4907992862743 | 19.8321777777778 | scenario_5% | 0.05 | 7154 | 197577 | 0.0791 | 0.146 | 0.4236 | 0.7342 | 0.9196 | 0.9839 | 1.16364503770443 |
| sens | HFpEF_BBJ | GCST90274819 | LIF | 15 | 21.0000221748047 | 19.5636094674556 | empirical_F_mean | 0.0213516120211891 | 7154 | 197577 | 0.0547 | 0.0857 | 0.2104 | 0.3933 | 0.5937 | 0.7639 | 1.2631612728671 |
| sens | HFpEF_BBJ | GCST90274819 | LIF | 15 | 21.0000221748047 | 19.5636094674556 | empirical_F_min | 0.019893087253713 | 7154 | 197577 | 0.0533 | 0.0825 | 0.199 | 0.3709 | 0.5638 | 0.7343 | 1.27412221115914 |
| sens | HFpEF_BBJ | GCST90274819 | LIF | 15 | 21.0000221748047 | 19.5636094674556 | scenario_1% | 0.01 | 7154 | 197577 | 0.0432 | 0.06 | 0.1211 | 0.2107 | 0.324 | 0.4495 | 1.41401339381371 |
| sens | HFpEF_BBJ | GCST90274819 | LIF | 15 | 21.0000221748047 | 19.5636094674556 | scenario_2% | 0.02 | 7154 | 197577 | 0.0534 | 0.0827 | 0.1998 | 0.3726 | 0.566 | 0.7365 | 1.273273756437 |

| analysis | outcome | gcst | gene | n_iv | mean_F | min_F | R2_source | R2_used | case_n | ctrl_n | power_OR1.03 | power_OR1.05 | power_OR1.10 | power_OR1.15 | power_OR1.20 | power_OR1.25 | OR_at_80pct |
|---|---|---|---|---|---|---|---|---|---|---|---|---|---|---|---|---|---|
| sens | HFpEF_BBJ | GCST90274819 | LIF | 15 | 21.0000221748047 | 19.5636094674556 | scenario_5% | 0.05 | 7154 | 197577 | 0.0791 | 0.146 | 0.4236 | 0.7342 | 0.9196 | 0.9839 | 1.16364503770443 |
| sens | HFpEF_BBJ | GCST90274820 | LIFR | 18 | 40.34341236663 | 19.571776 | empirical_F_mean | 0.049158173644367 | 7154 | 197577 | 0.0785 | 0.1442 | 0.4177 | 0.727 | 0.9153 | 0.9824 | 1.16516607366507 |
| sens | HFpEF_BBJ | GCST90274820 | LIFR | 18 | 40.34341236663 | 19.571776 | empirical_F_min | 0.0238816563651312 | 7154 | 197577 | 0.057 | 0.0911 | 0.2301 | 0.4312 | 0.6419 | 0.8087 | 1.24682175434264 |
| sens | HFpEF_BBJ | GCST90274820 | LIFR | 18 | 40.34341236663 | 19.571776 | scenario_1% | 0.01 | 7154 | 197577 | 0.0432 | 0.06 | 0.1211 | 0.2107 | 0.324 | 0.4495 | 1.41401339381371 |
| sens | HFpEF_BBJ | GCST90274820 | LIFR | 18 | 40.34341236663 | 19.571776 | scenario_2% | 0.02 | 7154 | 197577 | 0.0534 | 0.0827 | 0.1998 | 0.3726 | 0.566 | 0.7365 | 1.273273756437 |
| sens | HFpEF_BBJ | GCST90274820 | LIFR | 18 | 40.34341236663 | 19.571776 | scenario_5% | 0.05 | 7154 | 197577 | 0.0791 | 0.146 | 0.4236 | 0.7342 | 0.9196 | 0.9839 | 1.16364503770443 |
| main | HFpEF_BBJ | GCST90274840 | LTA | 3 | 1021.96297010951 | 86.617983819042 | empirical_F_mean | 0.194610645978129 | 7154 | 197577 | 0.1903 | 0.4316 | 0.9367 | 0.9992 | 1 | 1 | 1.07951882877612 |
| sens | HFpEF_BBJ | GCST90274840 | LTA | 12 | 271.424560966921 | 19.69140625 | empirical_F_mean | 0.217090086224497 | 7154 | 197577 | 0.2073 | 0.4713 | 0.9576 | 0.9997 | 1 | 1 | 1.07512330033001 |
| main | HFpEF_BBJ | GCST90274840 | LTA | 3 | 1021.96297010951 | 86.617983819042 | empirical_F_min | 0.0175356400806654 | 7154 | 197577 | 0.051 | 0.0773 | 0.1805 | 0.334 | 0.5123 | 0.68 | 1.29499479924554 |
| sens | HFpEF_BBJ | GCST90274840 | LTA | 12 | 271.424560966921 | 19.69140625 | empirical_F_min | 0.016018290275506 | 7154 | 197577 | 0.0496 | 0.0739 | 0.1686 | 0.3097 | 0.4772 | 0.6406 | 1.31111175873302 |
| main | HFpEF_BBJ | GCST90274840 | LTA | 3 | 1021.96297010951 | 86.617983819042 | scenario_1% | 0.01 | 7154 | 197577 | 0.0432 | 0.06 | 0.1211 | 0.2107 | 0.324 | 0.4495 | 1.41401339381371 |
| sens | HFpEF_BBJ | GCST90274840 | LTA | 12 | 271.424560966921 | 19.69140625 | scenario_1% | 0.01 | 7154 | 197577 | 0.0432 | 0.06 | 0.1211 | 0.2107 | 0.324 | 0.4495 | 1.41401339381371 |
| main | HFpEF_BBJ | GCST90274840 | LTA | 3 | 1021.96297010951 | 86.617983819042 | scenario_2% | 0.02 | 7154 | 197577 | 0.0534 | 0.0827 | 0.1998 | 0.3726 | 0.566 | 0.7365 | 1.273273756437 |
| sens | HFpEF_BBJ | GCST90274840 | LTA | 12 | 271.424560966921 | 19.69140625 | scenario_2% | 0.02 | 7154 | 197577 | 0.0534 | 0.0827 | 0.1998 | 0.3726 | 0.566 | 0.7365 | 1.273273756437 |
| main | HFpEF_BBJ | GCST90274840 | LTA | 3 | 1021.96297010951 | 86.617983819042 | scenario_5% | 0.05 | 7154 | 197577 | 0.0791 | 0.146 | 0.4236 | 0.7342 | 0.9196 | 0.9839 | 1.16364503770443 |
| sens | HFpEF_BBJ | GCST90274840 | LTA | 12 | 271.424560966921 | 19.69140625 | scenario_5% | 0.05 | 7154 | 197577 | 0.0791 | 0.146 | 0.4236 | 0.7342 | 0.9196 | 0.9839 | 1.16364503770443 |
| main | HFpEF_BBJ | GCST90274826 | MMP1 | 5 | 42.6903188822782 | 31.2179390274628 | empirical_F_mean | 0.0144471112290318 | 7154 | 197577 | 0.048 | 0.0704 | 0.1562 | 0.2842 | 0.4392 | 0.5962 | 1.33077246668283 |
| sens | HFpEF_BBJ | GCST90274826 | MMP1 | 15 | 28.6213074855555 | 19.8795296511957 | empirical_F_mean | 0.0290854702752662 | 7154 | 197577 | 0.0616 | 0.1022 | 0.2702 | 0.5047 | 0.7272 | 0.8784 | 1.22077424441043 |
| main | HFpEF_BBJ | GCST90274826 | MMP1 | 5 | 42.6903188822782 | 31.2179390274628 | empirical_F_min | 0.0105728775245322 | 7154 | 197577 | 0.0439 | 0.0614 | 0.1256 | 0.2203 | 0.3394 | 0.4701 | 1.399903936095 |
| sens | HFpEF_BBJ | GCST90274826 | MMP1 | 15 | 28.6213074855555 | 19.8795296511957 | empirical_F_min | 0.0202138950612069 | 7154 | 197577 | 0.0536 | 0.0832 | 0.2015 | 0.3759 | 0.5705 | 0.741 | 1.27159875468083 |
| main | HFpEF_BBJ | GCST90274826 | MMP1 | 5 | 42.6903188822782 | 31.2179390274628 | scenario_1% | 0.01 | 7154 | 197577 | 0.0432 | 0.06 | 0.1211 | 0.2107 | 0.324 | 0.4495 | 1.41401339381371 |
| sens | HFpEF_BBJ | GCST90274826 | MMP1 | 15 | 28.6213074855555 | 19.8795296511957 | scenario_1% | 0.01 | 7154 | 197577 | 0.0432 | 0.06 | 0.1211 | 0.2107 | 0.324 | 0.4495 | 1.41401339381371 |
| main | HFpEF_BBJ | GCST90274826 | MMP1 | 5 | 42.6903188822782 | 31.2179390274628 | scenario_2% | 0.02 | 7154 | 197577 | 0.0534 | 0.0827 | 0.1998 | 0.3726 | 0.566 | 0.7365 | 1.273273756437 |
| sens | HFpEF_BBJ | GCST90274826 | MMP1 | 15 | 28.6213074855555 | 19.8795296511957 | scenario_2% | 0.02 | 7154 | 197577 | 0.0534 | 0.0827 | 0.1998 | 0.3726 | 0.566 | 0.7365 | 1.273273756437 |
| main | HFpEF_BBJ | GCST90274826 | MMP1 | 5 | 42.6903188822782 | 31.2179390274628 | scenario_5% | 0.05 | 7154 | 197577 | 0.0791 | 0.146 | 0.4236 | 0.7342 | 0.9196 | 0.9839 | 1.16364503770443 |
| sens | HFpEF_BBJ | GCST90274826 | MMP1 | 15 | 28.6213074855555 | 19.8795296511957 | scenario_5% | 0.05 | 7154 | 197577 | 0.0791 | 0.146 | 0.4236 | 0.7342 | 0.9196 | 0.9839 | 1.16364503770443 |
| sens | HFpEF_BBJ | GCST90274827 | MMP10 | 9 | 21.1666814677173 | 19.6410123966942 | empirical_F_mean | 0.0129124910822538 | 7154 | 197577 | 0.0464 | 0.0669 | 0.1441 | 0.259 | 0.4007 | 0.549 | 1.35385133960438 |
| sens | HFpEF_BBJ | GCST90274827 | MMP10 | 9 | 21.1666814677173 | 19.6410123966942 | empirical_F_min | 0.0119830133760507 | 7154 | 197577 | 0.0454 | 0.0647 | 0.1368 | 0.2437 | 0.3767 | 0.5186 | 1.37027180788789 |
| sens | HFpEF_BBJ | GCST90274827 | MMP10 | 9 | 21.1666814677173 | 19.6410123966942 | scenario_1% | 0.01 | 7154 | 197577 | 0.0432 | 0.06 | 0.1211 | 0.2107 | 0.324 | 0.4495 | 1.41401339381371 |
| sens | HFpEF_BBJ | GCST90274827 | MMP10 | 9 | 21.1666814677173 | 19.6410123966942 | scenario_2% | 0.02 | 7154 | 197577 | 0.0534 | 0.0827 | 0.1998 | 0.3726 | 0.566 | 0.7365 | 1.273273756437 |
| sens | HFpEF_BBJ | GCST90274827 | MMP10 | 9 | 21.1666814677173 | 19.6410123966942 | scenario_5% | 0.05 | 7154 | 197577 | 0.0791 | 0.146 | 0.4236 | 0.7342 | 0.9196 | 0.9839 | 1.16364503770443 |
| sens | HFpEF_BBJ | GCST90274762 | NGF | 21 | 24.1654528216865 | 20.3156507917619 | empirical_F_mean | 0.0343906762822571 | 7154 | 197577 | 0.0662 | 0.1134 | 0.3105 | 0.5731 | 0.7963 | 0.9251 | 1.20104400746005 |
| sens | HFpEF_BBJ | GCST90274762 | NGF | 21 | 24.1654528216865 | 20.3156507917619 | empirical_F_min | 0.0289194372413054 | 7154 | 197577 | 0.0615 | 0.1019 | 0.2689 | 0.5025 | 0.7247 | 0.8766 | 1.22148557630928 |
| sens | HFpEF_BBJ | GCST90274762 | NGF | 21 | 24.1654528216865 | 20.3156507917619 | scenario_1% | 0.01 | 7154 | 197577 | 0.0432 | 0.06 | 0.1211 | 0.2107 | 0.324 | 0.4495 | 1.41401339381371 |
| sens | HFpEF_BBJ | GCST90274762 | NGF | 21 | 24.1654528216865 | 20.3156507917619 | scenario_2% | 0.02 | 7154 | 197577 | 0.0534 | 0.0827 | 0.1998 | 0.3726 | 0.566 | 0.7365 | 1.273273756437 |
| sens | HFpEF_BBJ | GCST90274762 | NGF | 21 | 24.1654528216865 | 20.3156507917619 | scenario_5% | 0.05 | 7154 | 197577 | 0.0791 | 0.146 | 0.4236 | 0.7342 | 0.9196 | 0.9839 | 1.16364503770443 |
| sens | HFpEF_BBJ | GCST90274828 | NRTN | 10 | 21.3728873404968 | 19.5253515625 | empirical_F_mean | 0.0144867804153695 | 7154 | 197577 | 0.048 | 0.0705 | 0.1565 | 0.2849 | 0.4402 | 0.5973 | 1.33023170837709 |
| sens | HFpEF_BBJ | GCST90274828 | NRTN | 10 | 21.3728873404968 | 19.5253515625 | empirical_F_min | 0.0132361576834709 | 7154 | 197577 | 0.0467 | 0.0676 | 0.1467 | 0.2644 | 0.4089 | 0.5592 | 1.34860291060179 |
| sens | HFpEF_BBJ | GCST90274828 | NRTN | 10 | 21.3728873404968 | 19.5253515625 | scenario_1% | 0.01 | 7154 | 197577 | 0.0432 | 0.06 | 0.1211 | 0.2107 | 0.324 | 0.4495 | 1.41401339381371 |
| sens | HFpEF_BBJ | GCST90274828 | NRTN | 10 | 21.3728873404968 | 19.5253515625 | scenario_2% | 0.02 | 7154 | 197577 | 0.0534 | 0.0827 | 0.1998 | 0.3726 | 0.566 | 0.7365 | 1.273273756437 |
| sens | HFpEF_BBJ | GCST90274828 | NRTN | 10 | 21.3728873404968 | 19.5253515625 | scenario_5% | 0.05 | 7154 | 197577 | 0.0791 | 0.146 | 0.4236 | 0.7342 | 0.9196 | 0.9839 | 1.16364503770443 |
| sens | HFpEF_BBJ | GCST90274829 | NTF3 | 18 | 22.9093724572618 | 19.5347321110716 | empirical_F_mean | 0.02794789814165 | 7154 | 197577 | 0.0606 | 0.0998 | 0.2615 | 0.4892 | 0.7101 | 0.8654 | 1.22578539820755 |
| sens | HFpEF_BBJ | GCST90274829 | NTF3 | 18 | 22.9093724572618 | 19.5347321110716 | empirical_F_min | 0.0238365149379253 | 7154 | 197577 | 0.057 | 0.091 | 0.2297 | 0.4305 | 0.6411 | 0.808 | 1.24708804423397 |
| sens | HFpEF_BBJ | GCST90274829 | NTF3 | 18 | 22.9093724572618 | 19.5347321110716 | scenario_1% | 0.01 | 7154 | 197577 | 0.0432 | 0.06 | 0.1211 | 0.2107 | 0.324 | 0.4495 | 1.41401339381371 |
| sens | HFpEF_BBJ | GCST90274829 | NTF3 | 18 | 22.9093724572618 | 19.5347321110716 | scenario_2% | 0.02 | 7154 | 197577 | 0.0534 | 0.0827 | 0.1998 | 0.3726 | 0.566 | 0.7365 | 1.273273756437 |
| sens | HFpEF_BBJ | GCST90274829 | NTF3 | 18 | 22.9093724572618 | 19.5347321110716 | scenario_5% | 0.05 | 7154 | 197577 | 0.0791 | 0.146 | 0.4236 | 0.7342 | 0.9196 | 0.9839 | 1.16364503770443 |
| main | HFpEF_BBJ | GCST90274831 | OSM | 3 | 58.3030393237461 | 30.1061922644664 | empirical_F_mean | 0.0118259319978907 | 7154 | 197577 | 0.0452 | 0.0643 | 0.1355 | 0.2411 | 0.3726 | 0.5134 | 1.37326708526449 |
| sens | HFpEF_BBJ | GCST90274831 | OSM | 16 | 29.1826768557312 | 20.1197752572989 | empirical_F_mean | 0.0316318034884694 | 7154 | 197577 | 0.0639 | 0.1076 | 0.2897 | 0.5384 | 0.7625 | 0.9034 | 1.21063418525281 |
| main | HFpEF_BBJ | GCST90274831 | OSM | 3 | 58.3030393237461 | 30.1061922644664 | empirical_F_min | 0.0061182717165879 | 7154 | 197577 | 0.0385 | 0.0502 | 0.0898 | 0.1455 | 0.2165 | 0.2994 | 1.56990762827937 |
| sens | HFpEF_BBJ | GCST90274831 | OSM | 16 | 29.1826768557312 | 20.1197752572989 | empirical_F_min | 0.0218217048818103 | 7154 | 197577 | 0.0551 | 0.0867 | 0.214 | 0.4005 | 0.603 | 0.7728 | 1.25988928820534 |
| main | HFpEF_BBJ | GCST90274831 | OSM | 3 | 58.3030393237461 | 30.1061922644664 | scenario_1% | 0.01 | 7154 | 197577 | 0.0432 | 0.06 | 0.1211 | 0.2107 | 0.324 | 0.4495 | 1.41401339381371 |
| sens | HFpEF_BBJ | GCST90274831 | OSM | 16 | 29.1826768557312 | 20.1197752572989 | scenario_1% | 0.01 | 7154 | 197577 | 0.0432 | 0.06 | 0.1211 | 0.2107 | 0.324 | 0.4495 | 1.41401339381371 |
| main | HFpEF_BBJ | GCST90274831 | OSM | 3 | 58.3030393237461 | 30.1061922644664 | scenario_2% | 0.02 | 7154 | 197577 | 0.0534 | 0.0827 | 0.1998 | 0.3726 | 0.566 | 0.7365 | 1.273273756437 |
| sens | HFpEF_BBJ | GCST90274831 | OSM | 16 | 29.1826768557312 | 20.1197752572989 | scenario_2% | 0.02 | 7154 | 197577 | 0.0534 | 0.0827 | 0.1998 | 0.3726 | 0.566 | 0.7365 | 1.273273756437 |
| main | HFpEF_BBJ | GCST90274831 | OSM | 3 | 58.3030393237461 | 30.1061922644664 | scenario_5% | 0.05 | 7154 | 197577 | 0.0791 | 0.146 | 0.4236 | 0.7342 | 0.9196 | 0.9839 | 1.16364503770443 |
| sens | HFpEF_BBJ | GCST90274831 | OSM | 16 | 29.1826768557312 | 20.1197752572989 | scenario_5% | 0.05 | 7154 | 197577 | 0.0791 | 0.146 | 0.4236 | 0.7342 | 0.9196 | 0.9839 | 1.16364503770443 |
| main | HFpEF_BBJ | GCST90274847 | PLAU | 5 | 54.176604402677 | 40.4527603101732 | empirical_F_mean | 0.018320018031756 | 7154 | 197577 | 0.0518 | 0.079 | 0.1867 | 0.3464 | 0.5299 | 0.6989 | 1.28755200853088 |
| sens | HFpEF_BBJ | GCST90274847 | PLAU | 24 | 28.4248400657454 | 19.6020421436004 | empirical_F_mean | 0.0462179218396299 | 7154 | 197577 | 0.0761 | 0.1381 | 0.3971 | 0.7005 | 0.8985 | 0.9763 | 1.17082176829197 |
| main | HFpEF_BBJ | GCST90274847 | PLAU | 5 | 54.176604402677 | 40.4527603101732 | empirical_F_min | 0.0136919579187484 | 7154 | 197577 | 0.0472 | 0.0687 | 0.1503 | 0.2719 | 0.4204 | 0.5734 | 1.34157511650737 |
| sens | HFpEF_BBJ | GCST90274847 | PLAU | 24 | 28.4248400657454 | 19.6020421436004 | empirical_F_min | 0.0318913844138685 | 7154 | 197577 | 0.0641 | 0.1082 | 0.2916 | 0.5417 | 0.7658 | 0.9056 | 1.20967482003486 |
| main | HFpEF_BBJ | GCST90274847 | PLAU | 5 | 54.176604402677 | 40.4527603101732 | scenario_1% | 0.01 | 7154 | 197577 | 0.0432 | 0.06 | 0.1211 | 0.2107 | 0.324 | 0.4495 | 1.41401339381371 |
| sens | HFpEF_BBJ | GCST90274847 | PLAU | 24 | 28.4248400657454 | 19.6020421436004 | scenario_1% | 0.01 | 7154 | 197577 | 0.0432 | 0.06 | 0.1211 | 0.2107 | 0.324 | 0.4495 | 1.41401339381371 |

| analysis | outcome | gcst | gene | n_iv | mean_F | min_F | R2_source | R2_used | case_n | ctrl_n | power_OR1.03 | power_OR1.05 | power_OR1.10 | power_OR1.15 | power_OR1.20 | power_OR1.25 | OR_at_80pct |
|---|---|---|---|---|---|---|---|---|---|---|---|---|---|---|---|---|---|
| main | HFpEF_BBJ | GCST90274847 | PLAU | 5 | 54.176604402677 | 40.4527603101732 | scenario_2% | 0.02 | 7154 | 197577 | 0.0534 | 0.0827 | 0.1998 | 0.3726 | 0.566 | 0.7365 | 1.273273756437 |
| sens | HFpEF_BBJ | GCST90274847 | PLAU | 24 | 28.4248400657454 | 19.6020421436004 | scenario_2% | 0.02 | 7154 | 197577 | 0.0534 | 0.0827 | 0.1998 | 0.3726 | 0.566 | 0.7365 | 1.273273756437 |
| main | HFpEF_BBJ | GCST90274847 | PLAU | 5 | 54.176604402677 | 40.4527603101732 | scenario_5% | 0.05 | 7154 | 197577 | 0.0791 | 0.146 | 0.4236 | 0.7342 | 0.9196 | 0.9839 | 1.16364503770443 |
| sens | HFpEF_BBJ | GCST90274847 | PLAU | 24 | 28.4248400657454 | 19.6020421436004 | scenario_5% | 0.05 | 7154 | 197577 | 0.0791 | 0.146 | 0.4236 | 0.7342 | 0.9196 | 0.9839 | 1.16364503770443 |
| sens | HFpEF_BBJ | GCST90274786 | S100A12 | 13 | 35.2137206320121 | 19.9511111111111 | empirical_F_mean | 0.0309996440003149 | 7154 | 197577 | 0.0633 | 0.1063 | 0.2849 | 0.5302 | 0.7541 | 0.8976 | 1.21302490934361 |
| sens | HFpEF_BBJ | GCST90274786 | S100A12 | 13 | 35.2137206320121 | 19.9511111111111 | empirical_F_min | 0.0175817044464777 | 7154 | 197577 | 0.0511 | 0.0774 | 0.1809 | 0.3347 | 0.5134 | 0.6811 | 1.29454233263573 |
| sens | HFpEF_BBJ | GCST90274786 | S100A12 | 13 | 35.2137206320121 | 19.9511111111111 | scenario_1% | 0.01 | 7154 | 197577 | 0.0432 | 0.06 | 0.1211 | 0.2107 | 0.324 | 0.4495 | 1.41401339381371 |
| sens | HFpEF_BBJ | GCST90274786 | S100A12 | 13 | 35.2137206320121 | 19.9511111111111 | scenario_2% | 0.02 | 7154 | 197577 | 0.0534 | 0.0827 | 0.1998 | 0.3726 | 0.566 | 0.7365 | 1.273273756437 |
| sens | HFpEF_BBJ | GCST90274786 | S100A12 | 13 | 35.2137206320121 | 19.9511111111111 | scenario_5% | 0.05 | 7154 | 197577 | 0.0791 | 0.146 | 0.4236 | 0.7342 | 0.9196 | 0.9839 | 1.16364503770443 |
| sens | HFpEF_BBJ | GCST90274834 | SIRT2 | 8 | 21.5219189631845 | 19.5758501112779 | empirical_F_mean | 0.0116701186775053 | 7154 | 197577 | 0.0451 | 0.064 | 0.1343 | 0.2385 | 0.3685 | 0.5081 | 1.37630651765585 |
| sens | HFpEF_BBJ | GCST90274834 | SIRT2 | 8 | 21.5219189631845 | 19.5758501112779 | empirical_F_min | 0.0106162760156259 | 7154 | 197577 | 0.0439 | 0.0615 | 0.126 | 0.221 | 0.3406 | 0.4716 | 1.39888981581501 |
| sens | HFpEF_BBJ | GCST90274834 | SIRT2 | 8 | 21.5219189631845 | 19.5758501112779 | scenario_1% | 0.01 | 7154 | 197577 | 0.0432 | 0.06 | 0.1211 | 0.2107 | 0.324 | 0.4495 | 1.41401339381371 |
| sens | HFpEF_BBJ | GCST90274834 | SIRT2 | 8 | 21.5219189631845 | 19.5758501112779 | scenario_2% | 0.02 | 7154 | 197577 | 0.0534 | 0.0827 | 0.1998 | 0.3726 | 0.566 | 0.7365 | 1.273273756437 |
| sens | HFpEF_BBJ | GCST90274834 | SIRT2 | 8 | 21.5219189631845 | 19.5758501112779 | scenario_5% | 0.05 | 7154 | 197577 | 0.0791 | 0.146 | 0.4236 | 0.7342 | 0.9196 | 0.9839 | 1.16364503770443 |
| main | HFpEF_BBJ | GCST90274835 | SLAMF1 | 5 | 72.3498162125436 | 35.1479591836735 | empirical_F_mean | 0.0244353237767024 | 7154 | 197577 | 0.0575 | 0.0923 | 0.2344 | 0.4393 | 0.6519 | 0.8175 | 1.24362173368652 |
| sens | HFpEF_BBJ | GCST90274835 | SLAMF1 | 19 | 35.0130417308387 | 19.8092429981635 | empirical_F_mean | 0.0450495838939113 | 7154 | 197577 | 0.0751 | 0.1357 | 0.3888 | 0.6894 | 0.891 | 0.9733 | 1.17323187999501 |
| main | HFpEF_BBJ | GCST90274835 | SLAMF1 | 5 | 72.3498162125436 | 35.1479591836735 | empirical_F_min | 0.0119007269652956 | 7154 | 197577 | 0.0453 | 0.0645 | 0.1361 | 0.2423 | 0.3745 | 0.5159 | 1.37183196780181 |
| sens | HFpEF_BBJ | GCST90274835 | SLAMF1 | 19 | 35.0130417308387 | 19.8092429981635 | empirical_F_min | 0.0255138614366065 | 7154 | 197577 | 0.0585 | 0.0946 | 0.2427 | 0.4549 | 0.6706 | 0.8336 | 1.23771808295146 |
| main | HFpEF_BBJ | GCST90274835 | SLAMF1 | 5 | 72.3498162125436 | 35.1479591836735 | scenario_1% | 0.01 | 7154 | 197577 | 0.0432 | 0.06 | 0.1211 | 0.2107 | 0.324 | 0.4495 | 1.41401339381371 |
| sens | HFpEF_BBJ | GCST90274835 | SLAMF1 | 19 | 35.0130417308387 | 19.8092429981635 | scenario_1% | 0.01 | 7154 | 197577 | 0.0432 | 0.06 | 0.1211 | 0.2107 | 0.324 | 0.4495 | 1.41401339381371 |
| main | HFpEF_BBJ | GCST90274835 | SLAMF1 | 5 | 72.3498162125436 | 35.1479591836735 | scenario_2% | 0.02 | 7154 | 197577 | 0.0534 | 0.0827 | 0.1998 | 0.3726 | 0.566 | 0.7365 | 1.273273756437 |
| sens | HFpEF_BBJ | GCST90274835 | SLAMF1 | 19 | 35.0130417308387 | 19.8092429981635 | scenario_2% | 0.02 | 7154 | 197577 | 0.0534 | 0.0827 | 0.1998 | 0.3726 | 0.566 | 0.7365 | 1.273273756437 |
| main | HFpEF_BBJ | GCST90274835 | SLAMF1 | 5 | 72.3498162125436 | 35.1479591836735 | scenario_5% | 0.05 | 7154 | 197577 | 0.0791 | 0.146 | 0.4236 | 0.7342 | 0.9196 | 0.9839 | 1.16364503770443 |
| sens | HFpEF_BBJ | GCST90274835 | SLAMF1 | 19 | 35.0130417308387 | 19.8092429981635 | scenario_5% | 0.05 | 7154 | 197577 | 0.0791 | 0.146 | 0.4236 | 0.7342 | 0.9196 | 0.9839 | 1.16364503770443 |
| sens | HFpEF_BBJ | GCST90274837 | STAMBP | 9 | 22.381592509519 | 19.8739001223705 | empirical_F_mean | 0.0136525093459651 | 7154 | 197577 | 0.0472 | 0.0686 | 0.15 | 0.2712 | 0.4194 | 0.5722 | 1.34216690535292 |
| sens | HFpEF_BBJ | GCST90274837 | STAMBP | 9 | 22.381592509519 | 19.8739001223705 | empirical_F_min | 0.0121249071346692 | 7154 | 197577 | 0.0456 | 0.065 | 0.1379 | 0.246 | 0.3804 | 0.5233 | 1.36762462771758 |
| sens | HFpEF_BBJ | GCST90274837 | STAMBP | 9 | 22.381592509519 | 19.8739001223705 | scenario_1% | 0.01 | 7154 | 197577 | 0.0432 | 0.06 | 0.1211 | 0.2107 | 0.324 | 0.4495 | 1.41401339381371 |
| sens | HFpEF_BBJ | GCST90274837 | STAMBP | 9 | 22.381592509519 | 19.8739001223705 | scenario_2% | 0.02 | 7154 | 197577 | 0.0534 | 0.0827 | 0.1998 | 0.3726 | 0.566 | 0.7365 | 1.273273756437 |
| sens | HFpEF_BBJ | GCST90274837 | STAMBP | 9 | 22.381592509519 | 19.8739001223705 | scenario_5% | 0.05 | 7154 | 197577 | 0.0791 | 0.146 | 0.4236 | 0.7342 | 0.9196 | 0.9839 | 1.16364503770443 |
| main | HFpEF_BBJ | GCST90274836 | SULT1A1 | 3 | 125.464550072996 | 29.8173476454294 | empirical_F_mean | 0.0253336394611918 | 7154 | 197577 | 0.0583 | 0.0942 | 0.2413 | 0.4523 | 0.6676 | 0.831 | 1.2386757979717 |
| sens | HFpEF_BBJ | GCST90274836 | SULT1A1 | 20 | 38.2145015974801 | 19.8514569227817 | empirical_F_mean | 0.0517453576498121 | 7154 | 197577 | 0.0806 | 0.1496 | 0.4356 | 0.7487 | 0.928 | 0.9865 | 1.16061773964233 |
| main | HFpEF_BBJ | GCST90274836 | SULT1A1 | 3 | 125.464550072996 | 29.8173476454294 | empirical_F_min | 0.0060596904046205 | 7154 | 197577 | 0.0385 | 0.05 | 0.0893 | 0.1446 | 0.2148 | 0.297 | 1.57365439677602 |
| sens | HFpEF_BBJ | GCST90274836 | SULT1A1 | 20 | 38.2145015974801 | 19.8514569227817 | empirical_F_min | 0.0269138514318022 | 7154 | 197577 | 0.0597 | 0.0976 | 0.2535 | 0.4748 | 0.6938 | 0.8526 | 1.23063897462593 |
| main | HFpEF_BBJ | GCST90274836 | SULT1A1 | 3 | 125.464550072996 | 29.8173476454294 | scenario_1% | 0.01 | 7154 | 197577 | 0.0432 | 0.06 | 0.1211 | 0.2107 | 0.324 | 0.4495 | 1.41401339381371 |
| sens | HFpEF_BBJ | GCST90274836 | SULT1A1 | 20 | 38.2145015974801 | 19.8514569227817 | scenario_1% | 0.01 | 7154 | 197577 | 0.0432 | 0.06 | 0.1211 | 0.2107 | 0.324 | 0.4495 | 1.41401339381371 |
| main | HFpEF_BBJ | GCST90274836 | SULT1A1 | 3 | 125.464550072996 | 29.8173476454294 | scenario_2% | 0.02 | 7154 | 197577 | 0.0534 | 0.0827 | 0.1998 | 0.3726 | 0.566 | 0.7365 | 1.273273756437 |
| sens | HFpEF_BBJ | GCST90274836 | SULT1A1 | 20 | 38.2145015974801 | 19.8514569227817 | scenario_2% | 0.02 | 7154 | 197577 | 0.0534 | 0.0827 | 0.1998 | 0.3726 | 0.566 | 0.7365 | 1.273273756437 |
| main | HFpEF_BBJ | GCST90274836 | SULT1A1 | 3 | 125.464550072996 | 29.8173476454294 | scenario_5% | 0.05 | 7154 | 197577 | 0.0791 | 0.146 | 0.4236 | 0.7342 | 0.9196 | 0.9839 | 1.16364503770443 |
| sens | HFpEF_BBJ | GCST90274836 | SULT1A1 | 20 | 38.2145015974801 | 19.8514569227817 | scenario_5% | 0.05 | 7154 | 197577 | 0.0791 | 0.146 | 0.4236 | 0.7342 | 0.9196 | 0.9839 | 1.16364503770443 |
| sens | HFpEF_BBJ | GCST90274838 | TGFA | 14 | 22.2985218943405 | 19.855936 | empirical_F_mean | 0.0211585326172922 | 7154 | 197577 | 0.0545 | 0.0853 | 0.2089 | 0.3904 | 0.5898 | 0.7601 | 1.26453999548407 |
| sens | HFpEF_BBJ | GCST90274838 | TGFA | 14 | 22.2985218943405 | 19.855936 | empirical_F_min | 0.0188439410746697 | 7154 | 197577 | 0.0523 | 0.0802 | 0.1908 | 0.3546 | 0.5414 | 0.7111 | 1.28287135671774 |
| sens | HFpEF_BBJ | GCST90274838 | TGFA | 14 | 22.2985218943405 | 19.855936 | scenario_1% | 0.01 | 7154 | 197577 | 0.0432 | 0.06 | 0.1211 | 0.2107 | 0.324 | 0.4495 | 1.41401339381371 |
| sens | HFpEF_BBJ | GCST90274838 | TGFA | 14 | 22.2985218943405 | 19.855936 | scenario_2% | 0.02 | 7154 | 197577 | 0.0534 | 0.0827 | 0.1998 | 0.3726 | 0.566 | 0.7365 | 1.273273756437 |
| sens | HFpEF_BBJ | GCST90274838 | TGFA | 14 | 22.2985218943405 | 19.855936 | scenario_5% | 0.05 | 7154 | 197577 | 0.0791 | 0.146 | 0.4236 | 0.7342 | 0.9196 | 0.9839 | 1.16364503770443 |
| sens | HFpEF_BBJ | GCST90274818 | TGFB1 | 19 | 21.8306241445173 | 19.5703697206263 | empirical_F_mean | 0.0281135028124182 | 7154 | 197577 | 0.0608 | 0.1002 | 0.2628 | 0.4915 | 0.7126 | 0.8674 | 1.22503535343514 |
| sens | HFpEF_BBJ | GCST90274818 | TGFB1 | 19 | 21.8306241445173 | 19.5703697206263 | empirical_F_min | 0.0252066061695465 | 7154 | 197577 | 0.0582 | 0.094 | 0.2403 | 0.4505 | 0.6654 | 0.8292 | 1.23935761037749 |
| sens | HFpEF_BBJ | GCST90274818 | TGFB1 | 19 | 21.8306241445173 | 19.5703697206263 | scenario_1% | 0.01 | 7154 | 197577 | 0.0432 | 0.06 | 0.1211 | 0.2107 | 0.324 | 0.4495 | 1.41401339381371 |
| sens | HFpEF_BBJ | GCST90274818 | TGFB1 | 19 | 21.8306241445173 | 19.5703697206263 | scenario_2% | 0.02 | 7154 | 197577 | 0.0534 | 0.0827 | 0.1998 | 0.3726 | 0.566 | 0.7365 | 1.273273756437 |
| sens | HFpEF_BBJ | GCST90274818 | TGFB1 | 19 | 21.8306241445173 | 19.5703697206263 | scenario_5% | 0.05 | 7154 | 197577 | 0.0791 | 0.146 | 0.4236 | 0.7342 | 0.9196 | 0.9839 | 1.16364503770443 |
| sens | HFpEF_BBJ | GCST90274839 | TNF | 14 | 21.9838136041068 | 19.7894139273356 | empirical_F_mean | 0.0208603584188366 | 7154 | 197577 | 0.0542 | 0.0846 | 0.2065 | 0.3858 | 0.5838 | 0.7542 | 1.26671067925366 |
| sens | HFpEF_BBJ | GCST90274839 | TNF | 14 | 21.9838136041068 | 19.7894139273356 | empirical_F_min | 0.0187808941145222 | 7154 | 197577 | 0.0522 | 0.0801 | 0.1903 | 0.3536 | 0.54 | 0.7097 | 1.28342303337789 |
| sens | HFpEF_BBJ | GCST90274839 | TNF | 14 | 21.9838136041068 | 19.7894139273356 | scenario_1% | 0.01 | 7154 | 197577 | 0.0432 | 0.06 | 0.1211 | 0.2107 | 0.324 | 0.4495 | 1.41401339381371 |
| sens | HFpEF_BBJ | GCST90274839 | TNF | 14 | 21.9838136041068 | 19.7894139273356 | scenario_2% | 0.02 | 7154 | 197577 | 0.0534 | 0.0827 | 0.1998 | 0.3726 | 0.566 | 0.7365 | 1.273273756437 |
| sens | HFpEF_BBJ | GCST90274839 | TNF | 14 | 21.9838136041068 | 19.7894139273356 | scenario_5% | 0.05 | 7154 | 197577 | 0.0791 | 0.146 | 0.4236 | 0.7342 | 0.9196 | 0.9839 | 1.16364503770443 |
| sens | HFpEF_BBJ | GCST90274830 | TNFRSF11B | 11 | 54.2770018234406 | 19.8767361111111 | empirical_F_mean | 0.0403784549676852 | 7154 | 197577 | 0.0713 | 0.1259 | 0.355 | 0.6418 | 0.8558 | 0.9577 | 1.18396268390535 |
| sens | HFpEF_BBJ | GCST90274830 | TNFRSF11B | 11 | 54.2770018234406 | 19.8767361111111 | empirical_F_min | 0.0148214427990036 | 7154 | 197577 | 0.0484 | 0.0712 | 0.1592 | 0.2903 | 0.4484 | 0.6071 | 1.32576751852808 |
| sens | HFpEF_BBJ | GCST90274830 | TNFRSF11B | 11 | 54.2770018234406 | 19.8767361111111 | scenario_1% | 0.01 | 7154 | 197577 | 0.0432 | 0.06 | 0.1211 | 0.2107 | 0.324 | 0.4495 | 1.41401339381371 |
| sens | HFpEF_BBJ | GCST90274830 | TNFRSF11B | 11 | 54.2770018234406 | 19.8767361111111 | scenario_2% | 0.02 | 7154 | 197577 | 0.0534 | 0.0827 | 0.1998 | 0.3726 | 0.566 | 0.7365 | 1.273273756437 |
| sens | HFpEF_BBJ | GCST90274830 | TNFRSF11B | 11 | 54.2770018234406 | 19.8767361111111 | scenario_5% | 0.05 | 7154 | 197577 | 0.0791 | 0.146 | 0.4236 | 0.7342 | 0.9196 | 0.9839 | 1.16364503770443 |
| sens | HFpEF_BBJ | GCST90274841 | TNFRSF9 | 19 | 27.8282161416693 | 19.9100594530321 | empirical_F_mean | 0.0358226463715533 | 7154 | 197577 | 0.0674 | 0.1164 | 0.3213 | 0.5903 | 0.8122 | 0.9345 | 1.19654284680835 |
| sens | HFpEF_BBJ | GCST90274841 | TNFRSF9 | 19 | 27.8282161416693 | 19.9100594530321 | empirical_F_min | 0.0256435355206901 | 7154 | 197577 | 0.0586 | 0.0949 | 0.2437 | 0.4568 | 0.6728 | 0.8355 | 1.23703582333532 |
| sens | HFpEF_BBJ | GCST90274841 | TNFRSF9 | 19 | 27.8282161416693 | 19.9100594530321 | scenario_1% | 0.01 | 7154 | 197577 | 0.0432 | 0.06 | 0.1211 | 0.2107 | 0.324 | 0.4495 | 1.41401339381371 |

| analysis | outcome | gcst | gene | n_iv | mean_F | min_F | R2_source | R2_used | case_n | ctrl_n | power_OR1.03 | power_OR1.05 | power_OR1.10 | power_OR1.15 | power_OR1.20 | power_OR1.25 | OR_at_80pct |
|---|---|---|---|---|---|---|---|---|---|---|---|---|---|---|---|---|---|
| sens | HFpEF_BBJ | GCST90274841 | TNFRSF9 | 19 | 27.8282161416693 | 19.9100594530321 | scenario_2% | 0.02 | 7154 | 197577 | 0.0534 | 0.0827 | 0.1998 | 0.3726 | 0.566 | 0.7365 | 1.273273756437 |
| sens | HFpEF_BBJ | GCST90274841 | TNFRSF9 | 19 | 27.8282161416693 | 19.9100594530321 | scenario_5% | 0.05 | 7154 | 197577 | 0.0791 | 0.146 | 0.4236 | 0.7342 | 0.9196 | 0.9839 | 1.16364503770443 |
| main | HFpEF_BBJ | GCST90274843 | TNFSF10 | 4 | 92.7589671852374 | 30.8119074978455 | empirical_F_mean | 0.0250281215068819 | 7154 | 197577 | 0.058 | 0.0936 | 0.2389 | 0.4479 | 0.6623 | 0.8265 | 1.24032516216095 |
| sens | HFpEF_BBJ | GCST90274843 | TNFSF10 | 15 | 40.4358406282309 | 19.6059503477637 | empirical_F_mean | 0.0410587404790292 | 7154 | 197577 | 0.0718 | 0.1274 | 0.36 | 0.6491 | 0.8615 | 0.9604 | 1.18227871521762 |
| main | HFpEF_BBJ | GCST90274843 | TNFSF10 | 4 | 92.7589671852374 | 30.8119074978455 | empirical_F_min | 0.0083485199678515 | 7154 | 197577 | 0.0413 | 0.0559 | 0.1079 | 0.1831 | 0.2788 | 0.3878 | 1.46415531957547 |
| sens | HFpEF_BBJ | GCST90274843 | TNFSF10 | 15 | 40.4358406282309 | 19.6059503477637 | empirical_F_min | 0.0199360839901992 | 7154 | 197577 | 0.0533 | 0.0826 | 0.1993 | 0.3716 | 0.5647 | 0.7352 | 1.27378008008827 |
| main | HFpEF_BBJ | GCST90274843 | TNFSF10 | 4 | 92.7589671852374 | 30.8119074978455 | scenario_1% | 0.01 | 7154 | 197577 | 0.0432 | 0.06 | 0.1211 | 0.2107 | 0.324 | 0.4495 | 1.41401339381371 |
| sens | HFpEF_BBJ | GCST90274843 | TNFSF10 | 15 | 40.4358406282309 | 19.6059503477637 | scenario_1% | 0.01 | 7154 | 197577 | 0.0432 | 0.06 | 0.1211 | 0.2107 | 0.324 | 0.4495 | 1.41401339381371 |
| main | HFpEF_BBJ | GCST90274843 | TNFSF10 | 4 | 92.7589671852374 | 30.8119074978455 | scenario_2% | 0.02 | 7154 | 197577 | 0.0534 | 0.0827 | 0.1998 | 0.3726 | 0.566 | 0.7365 | 1.273273756437 |
| sens | HFpEF_BBJ | GCST90274843 | TNFSF10 | 15 | 40.4358406282309 | 19.6059503477637 | scenario_2% | 0.02 | 7154 | 197577 | 0.0534 | 0.0827 | 0.1998 | 0.3726 | 0.566 | 0.7365 | 1.273273756437 |
| main | HFpEF_BBJ | GCST90274843 | TNFSF10 | 4 | 92.7589671852374 | 30.8119074978455 | scenario_5% | 0.05 | 7154 | 197577 | 0.0791 | 0.146 | 0.4236 | 0.7342 | 0.9196 | 0.9839 | 1.16364503770443 |
| sens | HFpEF_BBJ | GCST90274843 | TNFSF10 | 15 | 40.4358406282309 | 19.6059503477637 | scenario_5% | 0.05 | 7154 | 197577 | 0.0791 | 0.146 | 0.4236 | 0.7342 | 0.9196 | 0.9839 | 1.16364503770443 |
| main | HFpEF_BBJ | GCST90274844 | TNFSF11 | 4 | 105.02307180554 | 42.5104 | empirical_F_mean | 0.0283137853994749 | 7154 | 197577 | 0.061 | 0.1006 | 0.2643 | 0.4942 | 0.7157 | 0.8697 | 1.22413782440143 |
| sens | HFpEF_BBJ | GCST90274844 | TNFSF11 | 22 | 36.7477798730277 | 19.6500334150145 | empirical_F_mean | 0.0547406705874125 | 7154 | 197577 | 0.083 | 0.1558 | 0.4559 | 0.772 | 0.9405 | 0.9901 | 1.15578376617885 |
| main | HFpEF_BBJ | GCST90274844 | TNFSF11 | 4 | 105.02307180554 | 42.5104 | empirical_F_min | 0.0115091191109791 | 7154 | 197577 | 0.0449 | 0.0636 | 0.133 | 0.2358 | 0.3643 | 0.5026 | 1.37952240649516 |
| sens | HFpEF_BBJ | GCST90274844 | TNFSF11 | 22 | 36.7477798730277 | 19.6500334150145 | empirical_F_min | 0.0293052461352516 | 7154 | 197577 | 0.0618 | 0.1027 | 0.2719 | 0.5077 | 0.7304 | 0.8807 | 1.21984277343263 |
| main | HFpEF_BBJ | GCST90274844 | TNFSF11 | 4 | 105.02307180554 | 42.5104 | scenario_1% | 0.01 | 7154 | 197577 | 0.0432 | 0.06 | 0.1211 | 0.2107 | 0.324 | 0.4495 | 1.41401339381371 |
| sens | HFpEF_BBJ | GCST90274844 | TNFSF11 | 22 | 36.7477798730277 | 19.6500334150145 | scenario_1% | 0.01 | 7154 | 197577 | 0.0432 | 0.06 | 0.1211 | 0.2107 | 0.324 | 0.4495 | 1.41401339381371 |
| main | HFpEF_BBJ | GCST90274844 | TNFSF11 | 4 | 105.02307180554 | 42.5104 | scenario_2% | 0.02 | 7154 | 197577 | 0.0534 | 0.0827 | 0.1998 | 0.3726 | 0.566 | 0.7365 | 1.273273756437 |
| sens | HFpEF_BBJ | GCST90274844 | TNFSF11 | 22 | 36.7477798730277 | 19.6500334150145 | scenario_2% | 0.02 | 7154 | 197577 | 0.0534 | 0.0827 | 0.1998 | 0.3726 | 0.566 | 0.7365 | 1.273273756437 |
| main | HFpEF_BBJ | GCST90274844 | TNFSF11 | 4 | 105.02307180554 | 42.5104 | scenario_5% | 0.05 | 7154 | 197577 | 0.0791 | 0.146 | 0.4236 | 0.7342 | 0.9196 | 0.9839 | 1.16364503770443 |
| sens | HFpEF_BBJ | GCST90274844 | TNFSF11 | 22 | 36.7477798730277 | 19.6500334150145 | scenario_5% | 0.05 | 7154 | 197577 | 0.0791 | 0.146 | 0.4236 | 0.7342 | 0.9196 | 0.9839 | 1.16364503770443 |
| main | HFpEF_BBJ | GCST90274846 | TNFSF12 | 3 | 50.6837419398549 | 30.647296 | empirical_F_mean | 0.0102857659998625 | 7154 | 197577 | 0.0435 | 0.0607 | 0.1233 | 0.2155 | 0.3317 | 0.4598 | 1.40680214807973 |
| sens | HFpEF_BBJ | GCST90274846 | TNFSF12 | 23 | 25.4004315012173 | 19.569376615915 | empirical_F_mean | 0.0395875904594241 | 7154 | 197577 | 0.0706 | 0.1243 | 0.3492 | 0.6333 | 0.8489 | 0.9543 | 1.18597857275592 |
| main | HFpEF_BBJ | GCST90274846 | TNFSF12 | 3 | 50.6837419398549 | 30.647296 | empirical_F_min | 0.0062280081720107 | 7154 | 197577 | 0.0387 | 0.0505 | 0.0907 | 0.1474 | 0.2196 | 0.3038 | 1.5630683745086 |
| sens | HFpEF_BBJ | GCST90274846 | TNFSF12 | 23 | 25.4004315012173 | 19.569376615915 | empirical_F_min | 0.0305117137488797 | 7154 | 197577 | 0.0629 | 0.1052 | 0.2811 | 0.5238 | 0.7474 | 0.893 | 1.21492501289584 |
| main | HFpEF_BBJ | GCST90274846 | TNFSF12 | 3 | 50.6837419398549 | 30.647296 | scenario_1% | 0.01 | 7154 | 197577 | 0.0432 | 0.06 | 0.1211 | 0.2107 | 0.324 | 0.4495 | 1.41401339381371 |
| sens | HFpEF_BBJ | GCST90274846 | TNFSF12 | 23 | 25.4004315012173 | 19.569376615915 | scenario_1% | 0.01 | 7154 | 197577 | 0.0432 | 0.06 | 0.1211 | 0.2107 | 0.324 | 0.4495 | 1.41401339381371 |
| main | HFpEF_BBJ | GCST90274846 | TNFSF12 | 3 | 50.6837419398549 | 30.647296 | scenario_2% | 0.02 | 7154 | 197577 | 0.0534 | 0.0827 | 0.1998 | 0.3726 | 0.566 | 0.7365 | 1.273273756437 |
| sens | HFpEF_BBJ | GCST90274846 | TNFSF12 | 23 | 25.4004315012173 | 19.569376615915 | scenario_2% | 0.02 | 7154 | 197577 | 0.0534 | 0.0827 | 0.1998 | 0.3726 | 0.566 | 0.7365 | 1.273273756437 |
| main | HFpEF_BBJ | GCST90274846 | TNFSF12 | 3 | 50.6837419398549 | 30.647296 | scenario_5% | 0.05 | 7154 | 197577 | 0.0791 | 0.146 | 0.4236 | 0.7342 | 0.9196 | 0.9839 | 1.16364503770443 |
| sens | HFpEF_BBJ | GCST90274846 | TNFSF12 | 23 | 25.4004315012173 | 19.569376615915 | scenario_5% | 0.05 | 7154 | 197577 | 0.0791 | 0.146 | 0.4236 | 0.7342 | 0.9196 | 0.9839 | 1.16364503770443 |
| sens | HFpEF_BBJ | GCST90274842 | TNFSF14 | 18 | 38.2135874691105 | 20.0490086879038 | empirical_F_mean | 0.0465697107472805 | 7154 | 197577 | 0.0764 | 0.1388 | 0.3996 | 0.7038 | 0.9006 | 0.9771 | 1.1701151928291 |
| sens | HFpEF_BBJ | GCST90274842 | TNFSF14 | 18 | 38.2135874691105 | 20.0490086879038 | empirical_F_min | 0.0244631885489083 | 7154 | 197577 | 0.0575 | 0.0924 | 0.2346 | 0.4397 | 0.6524 | 0.8179 | 1.24346383875118 |
| sens | HFpEF_BBJ | GCST90274842 | TNFSF14 | 18 | 38.2135874691105 | 20.0490086879038 | scenario_1% | 0.01 | 7154 | 197577 | 0.0432 | 0.06 | 0.1211 | 0.2107 | 0.324 | 0.4495 | 1.41401339381371 |
| sens | HFpEF_BBJ | GCST90274842 | TNFSF14 | 18 | 38.2135874691105 | 20.0490086879038 | scenario_2% | 0.02 | 7154 | 197577 | 0.0534 | 0.0827 | 0.1998 | 0.3726 | 0.566 | 0.7365 | 1.273273756437 |
| sens | HFpEF_BBJ | GCST90274842 | TNFSF14 | 18 | 38.2135874691105 | 20.0490086879038 | scenario_5% | 0.05 | 7154 | 197577 | 0.0791 | 0.146 | 0.4236 | 0.7342 | 0.9196 | 0.9839 | 1.16364503770443 |
| sens | HFpEF_BBJ | GCST90274845 | TSLP | 12 | 22.3652931703222 | 19.6714585166399 | empirical_F_mean | 0.0181901093480517 | 7154 | 197577 | 0.0517 | 0.0788 | 0.1856 | 0.3443 | 0.527 | 0.6959 | 1.2887474347296 |
| sens | HFpEF_BBJ | GCST90274845 | TSLP | 12 | 22.3652931703222 | 19.6714585166399 | empirical_F_min | 0.016002085110389 | 7154 | 197577 | 0.0495 | 0.0739 | 0.1685 | 0.3094 | 0.4768 | 0.6402 | 1.31129773605577 |
| sens | HFpEF_BBJ | GCST90274845 | TSLP | 12 | 22.3652931703222 | 19.6714585166399 | scenario_1% | 0.01 | 7154 | 197577 | 0.0432 | 0.06 | 0.1211 | 0.2107 | 0.324 | 0.4495 | 1.41401339381371 |
| sens | HFpEF_BBJ | GCST90274845 | TSLP | 12 | 22.3652931703222 | 19.6714585166399 | scenario_2% | 0.02 | 7154 | 197577 | 0.0534 | 0.0827 | 0.1998 | 0.3726 | 0.566 | 0.7365 | 1.273273756437 |
| sens | HFpEF_BBJ | GCST90274845 | TSLP | 12 | 22.3652931703222 | 19.6714585166399 | scenario_5% | 0.05 | 7154 | 197577 | 0.0791 | 0.146 | 0.4236 | 0.7342 | 0.9196 | 0.9839 | 1.16364503770443 |
| main | HFpEF_BBJ | GCST90274848 | VEGFA | 3 | 537.612225935247 | 51.2998758126963 | empirical_F_mean | 0.105623944730329 | 7154 | 197577 | 0.1226 | 0.2601 | 0.7287 | 0.964 | 0.9983 | 1 | 1.10957897751293 |
| sens | HFpEF_BBJ | GCST90274848 | VEGFA | 20 | 99.1542956904783 | 19.634066587396 | empirical_F_mean | 0.13371082751029 | 7154 | 197577 | 0.1441 | 0.3162 | 0.824 | 0.9884 | 0.9998 | 1 | 1.09676828631682 |
| main | HFpEF_BBJ | GCST90274848 | VEGFA | 3 | 537.612225935247 | 51.2998758126963 | empirical_F_min | 0.0104103703997703 | 7154 | 197577 | 0.0437 | 0.061 | 0.1243 | 0.2176 | 0.335 | 0.4643 | 1.40376725057307 |
| sens | HFpEF_BBJ | GCST90274848 | VEGFA | 20 | 99.1542956904783 | 19.634066587396 | empirical_F_min | 0.0266195141484256 | 7154 | 197577 | 0.0595 | 0.097 | 0.2513 | 0.4706 | 0.6891 | 0.8488 | 1.23207653331956 |
| main | HFpEF_BBJ | GCST90274848 | VEGFA | 3 | 537.612225935247 | 51.2998758126963 | scenario_1% | 0.01 | 7154 | 197577 | 0.0432 | 0.06 | 0.1211 | 0.2107 | 0.324 | 0.4495 | 1.41401339381371 |
| sens | HFpEF_BBJ | GCST90274848 | VEGFA | 20 | 99.1542956904783 | 19.634066587396 | scenario_1% | 0.01 | 7154 | 197577 | 0.0432 | 0.06 | 0.1211 | 0.2107 | 0.324 | 0.4495 | 1.41401339381371 |
| main | HFpEF_BBJ | GCST90274848 | VEGFA | 3 | 537.612225935247 | 51.2998758126963 | scenario_2% | 0.02 | 7154 | 197577 | 0.0534 | 0.0827 | 0.1998 | 0.3726 | 0.566 | 0.7365 | 1.273273756437 |
| sens | HFpEF_BBJ | GCST90274848 | VEGFA | 20 | 99.1542956904783 | 19.634066587396 | scenario_2% | 0.02 | 7154 | 197577 | 0.0534 | 0.0827 | 0.1998 | 0.3726 | 0.566 | 0.7365 | 1.273273756437 |
| main | HFpEF_BBJ | GCST90274848 | VEGFA | 3 | 537.612225935247 | 51.2998758126963 | scenario_5% | 0.05 | 7154 | 197577 | 0.0791 | 0.146 | 0.4236 | 0.7342 | 0.9196 | 0.9839 | 1.16364503770443 |
| sens | HFpEF_BBJ | GCST90274848 | VEGFA | 20 | 99.1542956904783 | 19.634066587396 | scenario_5% | 0.05 | 7154 | 197577 | 0.0791 | 0.146 | 0.4236 | 0.7342 | 0.9196 | 0.9839 | 1.16364503770443 |
| sens | HFpEFmeta | GCST90274759 | ADA | 5 | 47.5149072720538 | 19.8512971476825 | empirical_F_mean | 0.0160745828162042 | 26743 | 456520 | 0.0862 | 0.1639 | 0.4785 | 0.7914 | 0.9469 | 0.9908 | 1.15182505654061 |
| sens | HFpEFmeta | GCST90274759 | ADA | 5 | 47.5149072720538 | 19.8512971476825 | empirical_F_min | 0.0067284087765719 | 26743 | 456520 | 0.0576 | 0.0926 | 0.2337 | 0.4335 | 0.6378 | 0.7977 | 1.250904425408 |
| sens | HFpEFmeta | GCST90274759 | ADA | 5 | 47.5149072720538 | 19.8512971476825 | scenario_1% | 0.01 | 26743 | 456520 | 0.068 | 0.1178 | 0.324 | 0.5892 | 0.805 | 0.9259 | 1.19853882461236 |
| sens | HFpEFmeta | GCST90274759 | ADA | 5 | 47.5149072720538 | 19.8512971476825 | scenario_2% | 0.02 | 26743 | 456520 | 0.0975 | 0.1934 | 0.566 | 0.871 | 0.9787 | 0.9979 | 1.13461769202034 |
| sens | HFpEFmeta | GCST90274759 | ADA | 5 | 47.5149072720538 | 19.8512971476825 | scenario_5% | 0.05 | 26743 | 456520 | 0.1814 | 0.4093 | 0.9196 | 0.9983 | 1 | 1 | 1.08245219126851 |
| sens | HFpEFmeta | GCST90274760 | ARTN | 14 | 21.6411293552155 | 19.6304113916806 | empirical_F_mean | 0.0205356635908805 | 26743 | 456520 | 0.099 | 0.1974 | 0.5771 | 0.8795 | 0.9813 | 0.9983 | 1.1326877333505 |
| sens | HFpEFmeta | GCST90274760 | ARTN | 14 | 21.6411293552155 | 19.6304113916806 | empirical_F_min | 0.0186301955661321 | 26743 | 456520 | 0.0936 | 0.1831 | 0.5367 | 0.847 | 0.9706 | 0.9964 | 1.13995464391309 |
| sens | HFpEFmeta | GCST90274760 | ARTN | 14 | 21.6411293552155 | 19.6304113916806 | scenario_1% | 0.01 | 26743 | 456520 | 0.068 | 0.1178 | 0.324 | 0.5892 | 0.805 | 0.9259 | 1.19853882461236 |
| sens | HFpEFmeta | GCST90274760 | ARTN | 14 | 21.6411293552155 | 19.6304113916806 | scenario_2% | 0.02 | 26743 | 456520 | 0.0975 | 0.1934 | 0.566 | 0.871 | 0.9787 | 0.9979 | 1.13461769202034 |
| sens | HFpEFmeta | GCST90274760 | ARTN | 14 | 21.6411293552155 | 19.6304113916806 | scenario_5% | 0.05 | 26743 | 456520 | 0.1814 | 0.4093 | 0.9196 | 0.9983 | 1 | 1 | 1.08245219126851 |

| analysis | outcome | gcst | gene | n_iv | mean_F | min_F | R2_source | R2_used | case_n | ctrl_n | power_OR1.03 | power_OR1.05 | power_OR1.10 | power_OR1.15 | power_OR1.20 | power_OR1.25 | OR_at_80pct |
|---|---|---|---|---|---|---|---|---|---|---|---|---|---|---|---|---|---|
| sens | HFpEFmeta | GCST90274761 | AXIN1 | 4 | 21.4448386560193 | 19.5613260663934 | empirical_F_mean | 0.0058141915709966 | 26743 | 456520 | 0.0546 | 0.0854 | 0.2079 | 0.3845 | 0.5752 | 0.7378 | 1.27439105965388 |
| sens | HFpEFmeta | GCST90274761 | AXIN1 | 4 | 21.4448386560193 | 19.5613260663934 | empirical_F_min | 0.005304204926926 | 26743 | 456520 | 0.0528 | 0.0813 | 0.1935 | 0.3563 | 0.5371 | 0.6985 | 1.29058626615285 |
| sens | HFpEFmeta | GCST90274761 | AXIN1 | 4 | 21.4448386560193 | 19.5613260663934 | scenario_1% | 0.01 | 26743 | 456520 | 0.068 | 0.1178 | 0.324 | 0.5892 | 0.805 | 0.9259 | 1.19853882461236 |
| sens | HFpEFmeta | GCST90274761 | AXIN1 | 4 | 21.4448386560193 | 19.5613260663934 | scenario_2% | 0.02 | 26743 | 456520 | 0.0975 | 0.1934 | 0.566 | 0.871 | 0.9787 | 0.9979 | 1.13461769202034 |
| sens | HFpEFmeta | GCST90274761 | AXIN1 | 4 | 21.4448386560193 | 19.5613260663934 | scenario_5% | 0.05 | 26743 | 456520 | 0.1814 | 0.4093 | 0.9196 | 0.9983 | 1 | 1 | 1.08245219126851 |
| sens | HFpEFmeta | GCST90274763 | CASP8 | 9 | 21.2538369968349 | 19.7960512497375 | empirical_F_mean | 0.0129655827172056 | 26743 | 456520 | 0.077 | 0.1404 | 0.402 | 0.7015 | 0.8945 | 0.9725 | 1.17120744802734 |
| sens | HFpEFmeta | GCST90274763 | CASP8 | 9 | 21.2538369968349 | 19.7960512497375 | empirical_F_min | 0.012077475897082 | 26743 | 456520 | 0.0744 | 0.1336 | 0.3791 | 0.6707 | 0.8726 | 0.9627 | 1.17821572558093 |
| sens | HFpEFmeta | GCST90274763 | CASP8 | 9 | 21.2538369968349 | 19.7960512497375 | scenario_1% | 0.01 | 26743 | 456520 | 0.068 | 0.1178 | 0.324 | 0.5892 | 0.805 | 0.9259 | 1.19853882461236 |
| sens | HFpEFmeta | GCST90274763 | CASP8 | 9 | 21.2538369968349 | 19.7960512497375 | scenario_2% | 0.02 | 26743 | 456520 | 0.0975 | 0.1934 | 0.566 | 0.871 | 0.9787 | 0.9979 | 1.13461769202034 |
| sens | HFpEFmeta | GCST90274763 | CASP8 | 9 | 21.2538369968349 | 19.7960512497375 | scenario_5% | 0.05 | 26743 | 456520 | 0.1814 | 0.4093 | 0.9196 | 0.9983 | 1 | 1 | 1.08245219126851 |
| main | HFpEFmeta | GCST90274764 | CCL11 | 3 | 40.5752354404604 | 37.8271242014812 | empirical_F_mean | 0.0082399787702114 | 26743 | 456520 | 0.0625 | 0.1043 | 0.2758 | 0.5095 | 0.7255 | 0.871 | 1.22228003394324 |
| sens | HFpEFmeta | GCST90274764 | CCL11 | 11 | 26.4288822621784 | 19.642624 | empirical_F_mean | 0.0196984182532715 | 26743 | 456520 | 0.0966 | 0.1911 | 0.5597 | 0.866 | 0.9772 | 0.9976 | 1.1357411962341 |
| main | HFpEFmeta | GCST90274764 | CCL11 | 3 | 40.5752354404604 | 37.8271242014812 | empirical_F_min | 0.0076833243646092 | 26743 | 456520 | 0.0608 | 0.1 | 0.2604 | 0.4823 | 0.6954 | 0.8473 | 1.2316861618132 |
| sens | HFpEFmeta | GCST90274764 | CCL11 | 11 | 26.4288822621784 | 19.642624 | empirical_F_min | 0.0146471053771645 | 26743 | 456520 | 0.082 | 0.1531 | 0.4441 | 0.7534 | 0.9268 | 0.9847 | 1.15988784228771 |
| main | HFpEFmeta | GCST90274764 | CCL11 | 3 | 40.5752354404604 | 37.8271242014812 | scenario_1% | 0.01 | 26743 | 456520 | 0.068 | 0.1178 | 0.324 | 0.5892 | 0.805 | 0.9259 | 1.19853882461236 |
| sens | HFpEFmeta | GCST90274764 | CCL11 | 11 | 26.4288822621784 | 19.642624 | scenario_1% | 0.01 | 26743 | 456520 | 0.068 | 0.1178 | 0.324 | 0.5892 | 0.805 | 0.9259 | 1.19853882461236 |
| main | HFpEFmeta | GCST90274764 | CCL11 | 3 | 40.5752354404604 | 37.8271242014812 | scenario_2% | 0.02 | 26743 | 456520 | 0.0975 | 0.1934 | 0.566 | 0.871 | 0.9787 | 0.9979 | 1.13461769202034 |
| sens | HFpEFmeta | GCST90274764 | CCL11 | 11 | 26.4288822621784 | 19.642624 | scenario_2% | 0.02 | 26743 | 456520 | 0.0975 | 0.1934 | 0.566 | 0.871 | 0.9787 | 0.9979 | 1.13461769202034 |
| main | HFpEFmeta | GCST90274764 | CCL11 | 3 | 40.5752354404604 | 37.8271242014812 | scenario_5% | 0.05 | 26743 | 456520 | 0.1814 | 0.4093 | 0.9196 | 0.9983 | 1 | 1 | 1.08245219126851 |
| sens | HFpEFmeta | GCST90274764 | CCL11 | 11 | 26.4288822621784 | 19.642624 | scenario_5% | 0.05 | 26743 | 456520 | 0.1814 | 0.4093 | 0.9196 | 0.9983 | 1 | 1 | 1.08245219126851 |
| main | HFpEFmeta | GCST90274824 | CCL13 | 4 | 178.038920891456 | 81.5422579003901 | empirical_F_mean | 0.0477635026537707 | 26743 | 456520 | 0.1752 | 0.3942 | 0.9077 | 0.9976 | 1 | 1 | 1.08446126954707 |
| sens | HFpEFmeta | GCST90274824 | CCL13 | 14 | 66.4025968374256 | 19.7185681451416 | empirical_F_mean | 0.0628200476126141 | 26743 | 456520 | 0.2167 | 0.492 | 0.9648 | 0.9998 | 1 | 1 | 1.07315896993091 |
| main | HFpEFmeta | GCST90274824 | CCL13 | 4 | 178.038920891456 | 81.5422579003901 | empirical_F_min | 0.022018300952131 | 26743 | 456520 | 0.1032 | 0.2085 | 0.6068 | 0.9004 | 0.987 | 0.999 | 1.12774234060495 |
| sens | HFpEFmeta | GCST90274824 | CCL13 | 14 | 66.4025968374256 | 19.7185681451416 | empirical_F_min | 0.0187137486901429 | 26743 | 456520 | 0.0938 | 0.1837 | 0.5385 | 0.8485 | 0.9711 | 0.9965 | 1.13961120832009 |
| main | HFpEFmeta | GCST90274824 | CCL13 | 4 | 178.038920891456 | 81.5422579003901 | scenario_1% | 0.01 | 26743 | 456520 | 0.068 | 0.1178 | 0.324 | 0.5892 | 0.805 | 0.9259 | 1.19853882461236 |
| sens | HFpEFmeta | GCST90274824 | CCL13 | 14 | 66.4025968374256 | 19.7185681451416 | scenario_1% | 0.01 | 26743 | 456520 | 0.068 | 0.1178 | 0.324 | 0.5892 | 0.805 | 0.9259 | 1.19853882461236 |
| main | HFpEFmeta | GCST90274824 | CCL13 | 4 | 178.038920891456 | 81.5422579003901 | scenario_2% | 0.02 | 26743 | 456520 | 0.0975 | 0.1934 | 0.566 | 0.871 | 0.9787 | 0.9979 | 1.13461769202034 |
| sens | HFpEFmeta | GCST90274824 | CCL13 | 14 | 66.4025968374256 | 19.7185681451416 | scenario_2% | 0.02 | 26743 | 456520 | 0.0975 | 0.1934 | 0.566 | 0.871 | 0.9787 | 0.9979 | 1.13461769202034 |
| main | HFpEFmeta | GCST90274824 | CCL13 | 4 | 178.038920891456 | 81.5422579003901 | scenario_5% | 0.05 | 26743 | 456520 | 0.1814 | 0.4093 | 0.9196 | 0.9983 | 1 | 1 | 1.08245219126851 |
| sens | HFpEFmeta | GCST90274824 | CCL13 | 14 | 66.4025968374256 | 19.7185681451416 | scenario_5% | 0.05 | 26743 | 456520 | 0.1814 | 0.4093 | 0.9196 | 0.9983 | 1 | 1 | 1.08245219126851 |
| main | HFpEFmeta | GCST90274765 | CCL19 | 3 | 181.950528382943 | 74.162491349481 | empirical_F_mean | 0.0366000667703712 | 26743 | 456520 | 0.1442 | 0.3159 | 0.8204 | 0.9869 | 0.9997 | 1 | 1.09722794684438 |
| sens | HFpEFmeta | GCST90274765 | CCL19 | 17 | 49.8148378431819 | 19.7910913872452 | empirical_F_mean | 0.0572901401231228 | 26743 | 456520 | 0.2015 | 0.4572 | 0.9495 | 0.9995 | 1 | 1 | 1.07677025886733 |
| main | HFpEFmeta | GCST90274765 | CCL19 | 3 | 181.950528382943 | 74.162491349481 | empirical_F_min | 0.0150266805580738 | 26743 | 456520 | 0.0831 | 0.1559 | 0.4534 | 0.764 | 0.9328 | 0.9866 | 1.1576226028277 |
| sens | HFpEFmeta | GCST90274765 | CCL19 | 17 | 49.8148378431819 | 19.7910913872452 | empirical_F_min | 0.0228073019404133 | 26743 | 456520 | 0.1055 | 0.2144 | 0.622 | 0.9101 | 0.9893 | 0.9993 | 1.12532219243125 |
| main | HFpEFmeta | GCST90274765 | CCL19 | 3 | 181.950528382943 | 74.162491349481 | scenario_1% | 0.01 | 26743 | 456520 | 0.068 | 0.1178 | 0.324 | 0.5892 | 0.805 | 0.9259 | 1.19853882461236 |
| sens | HFpEFmeta | GCST90274765 | CCL19 | 17 | 49.8148378431819 | 19.7910913872452 | scenario_1% | 0.01 | 26743 | 456520 | 0.068 | 0.1178 | 0.324 | 0.5892 | 0.805 | 0.9259 | 1.19853882461236 |
| main | HFpEFmeta | GCST90274765 | CCL19 | 3 | 181.950528382943 | 74.162491349481 | scenario_2% | 0.02 | 26743 | 456520 | 0.0975 | 0.1934 | 0.566 | 0.871 | 0.9787 | 0.9979 | 1.13461769202034 |
| sens | HFpEFmeta | GCST90274765 | CCL19 | 17 | 49.8148378431819 | 19.7910913872452 | scenario_2% | 0.02 | 26743 | 456520 | 0.0975 | 0.1934 | 0.566 | 0.871 | 0.9787 | 0.9979 | 1.13461769202034 |
| main | HFpEFmeta | GCST90274765 | CCL19 | 3 | 181.950528382943 | 74.162491349481 | scenario_5% | 0.05 | 26743 | 456520 | 0.1814 | 0.4093 | 0.9196 | 0.9983 | 1 | 1 | 1.08245219126851 |
| sens | HFpEFmeta | GCST90274765 | CCL19 | 17 | 49.8148378431819 | 19.7910913872452 | scenario_5% | 0.05 | 26743 | 456520 | 0.1814 | 0.4093 | 0.9196 | 0.9983 | 1 | 1 | 1.08245219126851 |
| main | HFpEFmeta | GCST90274821 | CCL2 | 3 | 168.886277333147 | 51.7432384718593 | empirical_F_mean | 0.0340019259639715 | 26743 | 456520 | 0.1369 | 0.2971 | 0.7918 | 0.9808 | 0.9994 | 1 | 1.10111230707896 |
| sens | HFpEFmeta | GCST90274821 | CCL2 | 13 | 55.7372073284797 | 19.598030551698 | empirical_F_mean | 0.0489989567106419 | 26743 | 456520 | 0.1786 | 0.4026 | 0.9145 | 0.998 | 1 | 1 | 1.08333359535891 |
| main | HFpEFmeta | GCST90274821 | CCL2 | 3 | 168.886277333147 | 51.7432384718593 | empirical_F_min | 0.0105000278286505 | 26743 | 456520 | 0.0696 | 0.1216 | 0.3374 | 0.6101 | 0.8236 | 0.937 | 1.19303692427908 |
| sens | HFpEFmeta | GCST90274821 | CCL2 | 13 | 55.7372073284797 | 19.598030551698 | empirical_F_min | 0.0172709693312153 | 26743 | 456520 | 0.0896 | 0.1729 | 0.5063 | 0.8193 | 0.9596 | 0.9941 | 1.14591430820549 |
| main | HFpEFmeta | GCST90274821 | CCL2 | 3 | 168.886277333147 | 51.7432384718593 | scenario_1% | 0.01 | 26743 | 456520 | 0.068 | 0.1178 | 0.324 | 0.5892 | 0.805 | 0.9259 | 1.19853882461236 |
| sens | HFpEFmeta | GCST90274821 | CCL2 | 13 | 55.7372073284797 | 19.598030551698 | scenario_1% | 0.01 | 26743 | 456520 | 0.068 | 0.1178 | 0.324 | 0.5892 | 0.805 | 0.9259 | 1.19853882461236 |
| main | HFpEFmeta | GCST90274821 | CCL2 | 3 | 168.886277333147 | 51.7432384718593 | scenario_2% | 0.02 | 26743 | 456520 | 0.0975 | 0.1934 | 0.566 | 0.871 | 0.9787 | 0.9979 | 1.13461769202034 |
| sens | HFpEFmeta | GCST90274821 | CCL2 | 13 | 55.7372073284797 | 19.598030551698 | scenario_2% | 0.02 | 26743 | 456520 | 0.0975 | 0.1934 | 0.566 | 0.871 | 0.9787 | 0.9979 | 1.13461769202034 |
| main | HFpEFmeta | GCST90274821 | CCL2 | 3 | 168.886277333147 | 51.7432384718593 | scenario_5% | 0.05 | 26743 | 456520 | 0.1814 | 0.4093 | 0.9196 | 0.9983 | 1 | 1 | 1.08245219126851 |
| sens | HFpEFmeta | GCST90274821 | CCL2 | 13 | 55.7372073284797 | 19.598030551698 | scenario_5% | 0.05 | 26743 | 456520 | 0.1814 | 0.4093 | 0.9196 | 0.9983 | 1 | 1 | 1.08245219126851 |
| sens | HFpEFmeta | GCST90274766 | CCL20 | 16 | 26.3564236381893 | 19.862978204542 | empirical_F_mean | 0.0285738307238328 | 26743 | 456520 | 0.1217 | 0.2573 | 0.7196 | 0.9587 | 0.9975 | 0.9999 | 1.11096778746527 |
| sens | HFpEFmeta | GCST90274766 | CCL20 | 16 | 26.3564236381893 | 19.862978204542 | empirical_F_min | 0.0215435604128254 | 26743 | 456520 | 0.1019 | 0.205 | 0.5975 | 0.8941 | 0.9854 | 0.9988 | 1.12926644833993 |
| sens | HFpEFmeta | GCST90274766 | CCL20 | 16 | 26.3564236381893 | 19.862978204542 | scenario_1% | 0.01 | 26743 | 456520 | 0.068 | 0.1178 | 0.324 | 0.5892 | 0.805 | 0.9259 | 1.19853882461236 |
| sens | HFpEFmeta | GCST90274766 | CCL20 | 16 | 26.3564236381893 | 19.862978204542 | scenario_2% | 0.02 | 26743 | 456520 | 0.0975 | 0.1934 | 0.566 | 0.871 | 0.9787 | 0.9979 | 1.13461769202034 |
| sens | HFpEFmeta | GCST90274766 | CCL20 | 16 | 26.3564236381893 | 19.862978204542 | scenario_5% | 0.05 | 26743 | 456520 | 0.1814 | 0.4093 | 0.9196 | 0.9983 | 1 | 1 | 1.08245219126851 |
| main | HFpEFmeta | GCST90274767 | CCL23 | 3 | 383.69513350851 | 29.7904682622269 | empirical_F_mean | 0.0761516682070282 | 26743 | 456520 | 0.2532 | 0.5699 | 0.9858 | 1 | 1 | 1 | 1.0661788460525 |
| sens | HFpEFmeta | GCST90274767 | CCL23 | 13 | 105.800134119843 | 19.7771828937802 | empirical_F_mean | 0.0926957993183365 | 26743 | 456520 | 0.2979 | 0.6542 | 0.9956 | 1 | 1 | 1 | 1.05976282484543 |
| main | HFpEFmeta | GCST90274767 | CCL23 | 3 | 383.69513350851 | 29.7904682622269 | empirical_F_min | 0.0060542388119401 | 26743 | 456520 | 0.0554 | 0.0873 | 0.2147 | 0.3976 | 0.5923 | 0.7548 | 1.26761800108757 |
| sens | HFpEFmeta | GCST90274767 | CCL23 | 13 | 105.800134119843 | 19.7771828937802 | empirical_F_min | 0.017428637541874 | 26743 | 456520 | 0.0901 | 0.1741 | 0.5099 | 0.8227 | 0.961 | 0.9944 | 1.14518462522098 |
| main | HFpEFmeta | GCST90274767 | CCL23 | 3 | 383.69513350851 | 29.7904682622269 | scenario_1% | 0.01 | 26743 | 456520 | 0.068 | 0.1178 | 0.324 | 0.5892 | 0.805 | 0.9259 | 1.19853882461236 |
| sens | HFpEFmeta | GCST90274767 | CCL23 | 13 | 105.800134119843 | 19.7771828937802 | scenario_1% | 0.01 | 26743 | 456520 | 0.068 | 0.1178 | 0.324 | 0.5892 | 0.805 | 0.9259 | 1.19853882461236 |
| main | HFpEFmeta | GCST90274767 | CCL23 | 3 | 383.69513350851 | 29.7904682622269 | scenario_2% | 0.02 | 26743 | 456520 | 0.0975 | 0.1934 | 0.566 | 0.871 | 0.9787 | 0.9979 | 1.13461769202034 |

| analysis | outcome | gcst | gene | n_iv | mean_F | min_F | R2_source | R2_used | case_n | ctrl_n | power_OR1.03 | power_OR1.05 | power_OR1.10 | power_OR1.15 | power_OR1.20 | power_OR1.25 | OR_at_80pct |
|---|---|---|---|---|---|---|---|---|---|---|---|---|---|---|---|---|---|
| sens | HFpEFmeta | GCST90274767 | CCL23 | 13 | 105.800134119843 | 19.7771828937802 | scenario_2% | 0.02 | 26743 | 456520 | 0.0975 | 0.1934 | 0.566 | 0.871 | 0.9787 | 0.9979 | 1.13461769202034 |
| main | HFpEFmeta | GCST90274767 | CCL23 | 3 | 383.69513350851 | 29.7904682622269 | scenario_5% | 0.05 | 26743 | 456520 | 0.1814 | 0.4093 | 0.9196 | 0.9983 | 1 | 1 | 1.08245219126851 |
| sens | HFpEFmeta | GCST90274767 | CCL23 | 13 | 105.800134119843 | 19.7771828937802 | scenario_5% | 0.05 | 26743 | 456520 | 0.1814 | 0.4093 | 0.9196 | 0.9983 | 1 | 1 | 1.08245219126851 |
| main | HFpEFmeta | GCST90274768 | CCL25 | 4 | 778.881661853397 | 61.9022234989946 | empirical_F_mean | 0.200860706395288 | 26743 | 456520 | 0.5574 | 0.9345 | 1 | 1 | 1 | 1 | 1.04015604643994 |
| sens | HFpEFmeta | GCST90274768 | CCL25 | 17 | 200.413678774267 | 19.6788964893437 | empirical_F_mean | 0.228163551616942 | 26743 | 456520 | 0.6114 | 0.9589 | 1 | 1 | 1 | 1 | 1.03762477145624 |
| main | HFpEFmeta | GCST90274768 | CCL25 | 4 | 778.881661853397 | 61.9022234989946 | empirical_F_min | 0.0167372266123721 | 26743 | 456520 | 0.0881 | 0.1689 | 0.494 | 0.8072 | 0.9543 | 0.9928 | 1.14846668076582 |
| sens | HFpEFmeta | GCST90274768 | CCL25 | 17 | 200.413678774267 | 19.6788964893437 | empirical_F_min | 0.0226781807458172 | 26743 | 456520 | 0.1051 | 0.2135 | 0.6195 | 0.9086 | 0.9889 | 0.9992 | 1.12570903486608 |
| main | HFpEFmeta | GCST90274768 | CCL25 | 4 | 778.881661853397 | 61.9022234989946 | scenario_1% | 0.01 | 26743 | 456520 | 0.068 | 0.1178 | 0.324 | 0.5892 | 0.805 | 0.9259 | 1.19853882461236 |
| sens | HFpEFmeta | GCST90274768 | CCL25 | 17 | 200.413678774267 | 19.6788964893437 | scenario_1% | 0.01 | 26743 | 456520 | 0.068 | 0.1178 | 0.324 | 0.5892 | 0.805 | 0.9259 | 1.19853882461236 |
| main | HFpEFmeta | GCST90274768 | CCL25 | 4 | 778.881661853397 | 61.9022234989946 | scenario_2% | 0.02 | 26743 | 456520 | 0.0975 | 0.1934 | 0.566 | 0.871 | 0.9787 | 0.9979 | 1.13461769202034 |
| sens | HFpEFmeta | GCST90274768 | CCL25 | 17 | 200.413678774267 | 19.6788964893437 | scenario_2% | 0.02 | 26743 | 456520 | 0.0975 | 0.1934 | 0.566 | 0.871 | 0.9787 | 0.9979 | 1.13461769202034 |
| main | HFpEFmeta | GCST90274768 | CCL25 | 4 | 778.881661853397 | 61.9022234989946 | scenario_5% | 0.05 | 26743 | 456520 | 0.1814 | 0.4093 | 0.9196 | 0.9983 | 1 | 1 | 1.08245219126851 |
| sens | HFpEFmeta | GCST90274768 | CCL25 | 17 | 200.413678774267 | 19.6788964893437 | scenario_5% | 0.05 | 26743 | 456520 | 0.1814 | 0.4093 | 0.9196 | 0.9983 | 1 | 1 | 1.08245219126851 |
| sens | HFpEFmeta | GCST90274769 | CCL28 | 8 | 21.3064821038198 | 20.0138504155125 | empirical_F_mean | 0.0115534681691403 | 26743 | 456520 | 0.0728 | 0.1296 | 0.3654 | 0.6514 | 0.8578 | 0.9555 | 1.18276479206652 |
| sens | HFpEFmeta | GCST90274769 | CCL28 | 8 | 21.3064821038198 | 20.0138504155125 | empirical_F_min | 0.0108534878659696 | 26743 | 456520 | 0.0707 | 0.1243 | 0.3469 | 0.6243 | 0.8358 | 0.9439 | 1.18940529670082 |
| sens | HFpEFmeta | GCST90274769 | CCL28 | 8 | 21.3064821038198 | 20.0138504155125 | scenario_1% | 0.01 | 26743 | 456520 | 0.068 | 0.1178 | 0.324 | 0.5892 | 0.805 | 0.9259 | 1.19853882461236 |
| sens | HFpEFmeta | GCST90274769 | CCL28 | 8 | 21.3064821038198 | 20.0138504155125 | scenario_2% | 0.02 | 26743 | 456520 | 0.0975 | 0.1934 | 0.566 | 0.871 | 0.9787 | 0.9979 | 1.13461769202034 |
| sens | HFpEFmeta | GCST90274769 | CCL28 | 8 | 21.3064821038198 | 20.0138504155125 | scenario_5% | 0.05 | 26743 | 456520 | 0.1814 | 0.4093 | 0.9196 | 0.9983 | 1 | 1 | 1.08245219126851 |
| main | HFpEFmeta | GCST90274825 | CCL3 | 4 | 275.473087356253 | 29.7226886145405 | empirical_F_mean | 0.0734229102401891 | 26743 | 456520 | 0.2458 | 0.5546 | 0.9828 | 1 | 1 | 1 | 1.06744670780267 |
| sens | HFpEFmeta | GCST90274825 | CCL3 | 9 | 135.156502655912 | 20.1515797325377 | empirical_F_mean | 0.0818185053534551 | 26743 | 456520 | 0.2686 | 0.6003 | 0.9904 | 1 | 1 | 1 | 1.0637566724764 |
| main | HFpEFmeta | GCST90274825 | CCL3 | 4 | 275.473087356253 | 29.7226886145405 | empirical_F_min | 0.0080539891560122 | 26743 | 456520 | 0.0619 | 0.1029 | 0.2707 | 0.5005 | 0.7157 | 0.8635 | 1.2252983687477 |
| sens | HFpEFmeta | GCST90274825 | CCL3 | 9 | 135.156502655912 | 20.1515797325377 | empirical_F_min | 0.0122940858228443 | 26743 | 456520 | 0.075 | 0.1353 | 0.3847 | 0.6785 | 0.8783 | 0.9654 | 1.17642950146035 |
| main | HFpEFmeta | GCST90274825 | CCL3 | 4 | 275.473087356253 | 29.7226886145405 | scenario_1% | 0.01 | 26743 | 456520 | 0.068 | 0.1178 | 0.324 | 0.5892 | 0.805 | 0.9259 | 1.19853882461236 |
| sens | HFpEFmeta | GCST90274825 | CCL3 | 9 | 135.156502655912 | 20.1515797325377 | scenario_1% | 0.01 | 26743 | 456520 | 0.068 | 0.1178 | 0.324 | 0.5892 | 0.805 | 0.9259 | 1.19853882461236 |
| main | HFpEFmeta | GCST90274825 | CCL3 | 4 | 275.473087356253 | 29.7226886145405 | scenario_2% | 0.02 | 26743 | 456520 | 0.0975 | 0.1934 | 0.566 | 0.871 | 0.9787 | 0.9979 | 1.13461769202034 |
| sens | HFpEFmeta | GCST90274825 | CCL3 | 9 | 135.156502655912 | 20.1515797325377 | scenario_2% | 0.02 | 26743 | 456520 | 0.0975 | 0.1934 | 0.566 | 0.871 | 0.9787 | 0.9979 | 1.13461769202034 |
| main | HFpEFmeta | GCST90274825 | CCL3 | 4 | 275.473087356253 | 29.7226886145405 | scenario_5% | 0.05 | 26743 | 456520 | 0.1814 | 0.4093 | 0.9196 | 0.9983 | 1 | 1 | 1.08245219126851 |
| sens | HFpEFmeta | GCST90274825 | CCL3 | 9 | 135.156502655912 | 20.1515797325377 | scenario_5% | 0.05 | 26743 | 456520 | 0.1814 | 0.4093 | 0.9196 | 0.9983 | 1 | 1 | 1.08245219126851 |
| sens | HFpEFmeta | GCST90274770 | CCL4 | 11 | 71.0664022624415 | 19.7284027777778 | empirical_F_mean | 0.0528086819071068 | 26743 | 456520 | 0.1891 | 0.4281 | 0.9327 | 0.9989 | 1 | 1 | 1.08011909452345 |
| sens | HFpEFmeta | GCST90274770 | CCL4 | 11 | 71.0664022624415 | 19.7284027777778 | empirical_F_min | 0.0147109833254991 | 26743 | 456520 | 0.0822 | 0.1536 | 0.4457 | 0.7552 | 0.9279 | 0.9851 | 1.15949992333785 |
| sens | HFpEFmeta | GCST90274770 | CCL4 | 11 | 71.0664022624415 | 19.7284027777778 | scenario_1% | 0.01 | 26743 | 456520 | 0.068 | 0.1178 | 0.324 | 0.5892 | 0.805 | 0.9259 | 1.19853882461236 |
| sens | HFpEFmeta | GCST90274770 | CCL4 | 11 | 71.0664022624415 | 19.7284027777778 | scenario_2% | 0.02 | 26743 | 456520 | 0.0975 | 0.1934 | 0.566 | 0.871 | 0.9787 | 0.9979 | 1.13461769202034 |
| sens | HFpEFmeta | GCST90274770 | CCL4 | 11 | 71.0664022624415 | 19.7284027777778 | scenario_5% | 0.05 | 26743 | 456520 | 0.1814 | 0.4093 | 0.9196 | 0.9983 | 1 | 1 | 1.08245219126851 |
| main | HFpEFmeta | GCST90274823 | CCL7 | 3 | 36.9605752131616 | 31.0852969632658 | empirical_F_mean | 0.0075077541899311 | 26743 | 456520 | 0.0602 | 0.0986 | 0.2555 | 0.4735 | 0.6854 | 0.8391 | 1.23490040843871 |
| sens | HFpEFmeta | GCST90274823 | CCL7 | 10 | 26.3016367073693 | 19.8539960201768 | empirical_F_mean | 0.0178215877103033 | 26743 | 456520 | 0.0912 | 0.177 | 0.5188 | 0.831 | 0.9644 | 0.9952 | 1.14341167047399 |
| main | HFpEFmeta | GCST90274823 | CCL7 | 3 | 36.9605752131616 | 31.0852969632658 | empirical_F_min | 0.0063168293763756 | 26743 | 456520 | 0.0563 | 0.0893 | 0.2221 | 0.4117 | 0.6105 | 0.7723 | 1.26073440070508 |
| sens | HFpEFmeta | GCST90274823 | CCL7 | 10 | 26.3016367073693 | 19.8539960201768 | empirical_F_min | 0.0134586446053039 | 26743 | 456520 | 0.0785 | 0.1441 | 0.4145 | 0.7176 | 0.9051 | 0.9768 | 1.1676485611803 |
| main | HFpEFmeta | GCST90274823 | CCL7 | 3 | 36.9605752131616 | 31.0852969632658 | scenario_1% | 0.01 | 26743 | 456520 | 0.068 | 0.1178 | 0.324 | 0.5892 | 0.805 | 0.9259 | 1.19853882461236 |
| sens | HFpEFmeta | GCST90274823 | CCL7 | 10 | 26.3016367073693 | 19.8539960201768 | scenario_1% | 0.01 | 26743 | 456520 | 0.068 | 0.1178 | 0.324 | 0.5892 | 0.805 | 0.9259 | 1.19853882461236 |
| main | HFpEFmeta | GCST90274823 | CCL7 | 3 | 36.9605752131616 | 31.0852969632658 | scenario_2% | 0.02 | 26743 | 456520 | 0.0975 | 0.1934 | 0.566 | 0.871 | 0.9787 | 0.9979 | 1.13461769202034 |
| sens | HFpEFmeta | GCST90274823 | CCL7 | 10 | 26.3016367073693 | 19.8539960201768 | scenario_2% | 0.02 | 26743 | 456520 | 0.0975 | 0.1934 | 0.566 | 0.871 | 0.9787 | 0.9979 | 1.13461769202034 |
| main | HFpEFmeta | GCST90274823 | CCL7 | 3 | 36.9605752131616 | 31.0852969632658 | scenario_5% | 0.05 | 26743 | 456520 | 0.1814 | 0.4093 | 0.9196 | 0.9983 | 1 | 1 | 1.08245219126851 |
| sens | HFpEFmeta | GCST90274823 | CCL7 | 10 | 26.3016367073693 | 19.8539960201768 | scenario_5% | 0.05 | 26743 | 456520 | 0.1814 | 0.4093 | 0.9196 | 0.9983 | 1 | 1 | 1.08245219126851 |
| sens | HFpEFmeta | GCST90274822 | CCL8 | 18 | 216.113351682873 | 19.662687893843 | empirical_F_mean | 0.260236207658525 | 26743 | 456520 | 0.6684 | 0.9767 | 1 | 1 | 1 | 1 | 1.03518326402616 |
| sens | HFpEFmeta | GCST90274822 | CCL8 | 18 | 216.113351682873 | 19.662687893843 | empirical_F_min | 0.0239924400101441 | 26743 | 456520 | 0.1088 | 0.2233 | 0.6439 | 0.9231 | 0.992 | 0.9995 | 1.12192781035629 |
| sens | HFpEFmeta | GCST90274822 | CCL8 | 18 | 216.113351682873 | 19.662687893843 | scenario_1% | 0.01 | 26743 | 456520 | 0.068 | 0.1178 | 0.324 | 0.5892 | 0.805 | 0.9259 | 1.19853882461236 |
| sens | HFpEFmeta | GCST90274822 | CCL8 | 18 | 216.113351682873 | 19.662687893843 | scenario_2% | 0.02 | 26743 | 456520 | 0.0975 | 0.1934 | 0.566 | 0.871 | 0.9787 | 0.9979 | 1.13461769202034 |
| sens | HFpEFmeta | GCST90274822 | CCL8 | 18 | 216.113351682873 | 19.662687893843 | scenario_5% | 0.05 | 26743 | 456520 | 0.1814 | 0.4093 | 0.9196 | 0.9983 | 1 | 1 | 1.08245219126851 |
| main | HFpEFmeta | GCST90274771 | CD244 | 3 | 129.245009817383 | 31.2179390274628 | empirical_F_mean | 0.0260903463468915 | 26743 | 456520 | 0.1148 | 0.2389 | 0.6803 | 0.9419 | 0.9953 | 0.9998 | 1.11652985692664 |
| sens | HFpEFmeta | GCST90274771 | CD244 | 12 | 48.6540500857266 | 19.5443555267199 | empirical_F_mean | 0.0395008636999614 | 26743 | 456520 | 0.1522 | 0.3366 | 0.8482 | 0.9915 | 0.9999 | 1 | 1.09337209818762 |
| main | HFpEFmeta | GCST90274771 | CD244 | 3 | 129.245009817383 | 31.2179390274628 | empirical_F_min | 0.0063437265147193 | 26743 | 456520 | 0.0564 | 0.0895 | 0.2228 | 0.4132 | 0.6123 | 0.774 | 1.26005780631636 |
| sens | HFpEFmeta | GCST90274771 | CD244 | 12 | 48.6540500857266 | 19.5443555267199 | empirical_F_min | 0.0158988279917126 | 26743 | 456520 | 0.0857 | 0.1625 | 0.4744 | 0.787 | 0.9447 | 0.9902 | 1.15275424508041 |
| main | HFpEFmeta | GCST90274771 | CD244 | 3 | 129.245009817383 | 31.2179390274628 | scenario_1% | 0.01 | 26743 | 456520 | 0.068 | 0.1178 | 0.324 | 0.5892 | 0.805 | 0.9259 | 1.19853882461236 |
| sens | HFpEFmeta | GCST90274771 | CD244 | 12 | 48.6540500857266 | 19.5443555267199 | scenario_1% | 0.01 | 26743 | 456520 | 0.068 | 0.1178 | 0.324 | 0.5892 | 0.805 | 0.9259 | 1.19853882461236 |
| main | HFpEFmeta | GCST90274771 | CD244 | 3 | 129.245009817383 | 31.2179390274628 | scenario_2% | 0.02 | 26743 | 456520 | 0.0975 | 0.1934 | 0.566 | 0.871 | 0.9787 | 0.9979 | 1.13461769202034 |
| sens | HFpEFmeta | GCST90274771 | CD244 | 12 | 48.6540500857266 | 19.5443555267199 | scenario_2% | 0.02 | 26743 | 456520 | 0.0975 | 0.1934 | 0.566 | 0.871 | 0.9787 | 0.9979 | 1.13461769202034 |
| main | HFpEFmeta | GCST90274771 | CD244 | 3 | 129.245009817383 | 31.2179390274628 | scenario_5% | 0.05 | 26743 | 456520 | 0.1814 | 0.4093 | 0.9196 | 0.9983 | 1 | 1 | 1.08245219126851 |
| sens | HFpEFmeta | GCST90274771 | CD244 | 12 | 48.6540500857266 | 19.5443555267199 | scenario_5% | 0.05 | 26743 | 456520 | 0.1814 | 0.4093 | 0.9196 | 0.9983 | 1 | 1 | 1.08245219126851 |
| sens | HFpEFmeta | GCST90274832 | CD274 | 17 | 28.2121148288008 | 19.7790858725762 | empirical_F_mean | 0.0324931612336234 | 26743 | 456520 | 0.1327 | 0.2861 | 0.7735 | 0.9762 | 0.9991 | 1 | 1.10358957767838 |
| sens | HFpEFmeta | GCST90274832 | CD274 | 17 | 28.2121148288008 | 19.7790858725762 | empirical_F_min | 0.0227934853061763 | 26743 | 456520 | 0.1054 | 0.2143 | 0.6217 | 0.9099 | 0.9892 | 0.9993 | 1.12536341937122 |
| sens | HFpEFmeta | GCST90274832 | CD274 | 17 | 28.2121148288008 | 19.7790858725762 | scenario_1% | 0.01 | 26743 | 456520 | 0.068 | 0.1178 | 0.324 | 0.5892 | 0.805 | 0.9259 | 1.19853882461236 |
| sens | HFpEFmeta | GCST90274832 | CD274 | 17 | 28.2121148288008 | 19.7790858725762 | scenario_2% | 0.02 | 26743 | 456520 | 0.0975 | 0.1934 | 0.566 | 0.871 | 0.9787 | 0.9979 | 1.13461769202034 |

| analysis | outcome | gcst | gene | n_iv | mean_F | min_F | R2_source | R2_used | case_n | ctrl_n | power_OR1.03 | power_OR1.05 | power_OR1.10 | power_OR1.15 | power_OR1.20 | power_OR1.25 | OR_at_80pct |
|---|---|---|---|---|---|---|---|---|---|---|---|---|---|---|---|---|---|
| sens | HFpEFmeta | GCST90274832 | CD274 | 17 | 28.2121148288008 | 19.7790858725762 | scenario_5% | 0.05 | 26743 | 456520 | 0.1814 | 0.4093 | 0.9196 | 0.9983 | 1 | 1 | 1.08245219126851 |
| sens | HFpEFmeta | GCST90274772 | CD40LG | 8 | 181.00721093661 | 19.6230149388864 | empirical_F_mean | 0.097100314310244 | 26743 | 456520 | 0.3096 | 0.6744 | 0.9968 | 1 | 1 | 1 | 1.05834455765341 |
| sens | HFpEFmeta | GCST90274772 | CD40LG | 8 | 181.00721093661 | 19.6230149388864 | empirical_F_min | 0.0106418201815566 | 26743 | 456520 | 0.07 | 0.1227 | 0.3412 | 0.6158 | 0.8286 | 0.9398 | 1.19155587456313 |
| sens | HFpEFmeta | GCST90274772 | CD40LG | 8 | 181.00721093661 | 19.6230149388864 | scenario_1% | 0.01 | 26743 | 456520 | 0.068 | 0.1178 | 0.324 | 0.5892 | 0.805 | 0.9259 | 1.19853882461236 |
| sens | HFpEFmeta | GCST90274772 | CD40LG | 8 | 181.00721093661 | 19.6230149388864 | scenario_2% | 0.02 | 26743 | 456520 | 0.0975 | 0.1934 | 0.566 | 0.871 | 0.9787 | 0.9979 | 1.13461769202034 |
| sens | HFpEFmeta | GCST90274772 | CD40LG | 8 | 181.00721093661 | 19.6230149388864 | scenario_5% | 0.05 | 26743 | 456520 | 0.1814 | 0.4093 | 0.9196 | 0.9983 | 1 | 1 | 1.08245219126851 |
| sens | HFpEFmeta | GCST90274773 | CD5 | 8 | 31.544735215018 | 19.8276966892132 | empirical_F_mean | 0.0170933123613737 | 26743 | 456520 | 0.0891 | 0.1715 | 0.5023 | 0.8153 | 0.9579 | 0.9937 | 1.14674952742866 |
| sens | HFpEFmeta | GCST90274773 | CD5 | 8 | 31.544735215018 | 19.8276966892132 | empirical_F_min | 0.010752672602684 | 26743 | 456520 | 0.0704 | 0.1235 | 0.3442 | 0.6203 | 0.8324 | 0.942 | 1.19042077804153 |
| sens | HFpEFmeta | GCST90274773 | CD5 | 8 | 31.544735215018 | 19.8276966892132 | scenario_1% | 0.01 | 26743 | 456520 | 0.068 | 0.1178 | 0.324 | 0.5892 | 0.805 | 0.9259 | 1.19853882461236 |
| sens | HFpEFmeta | GCST90274773 | CD5 | 8 | 31.544735215018 | 19.8276966892132 | scenario_2% | 0.02 | 26743 | 456520 | 0.0975 | 0.1934 | 0.566 | 0.871 | 0.9787 | 0.9979 | 1.13461769202034 |
| sens | HFpEFmeta | GCST90274773 | CD5 | 8 | 31.544735215018 | 19.8276966892132 | scenario_5% | 0.05 | 26743 | 456520 | 0.1814 | 0.4093 | 0.9196 | 0.9983 | 1 | 1 | 1.08245219126851 |
| sens | HFpEFmeta | GCST90274774 | CD6 | 8 | 305.983646820265 | 20.4427642632771 | empirical_F_mean | 0.162779082093211 | 26743 | 456520 | 0.4738 | 0.8777 | 1 | 1 | 1 | 1 | 1.04471896809576 |
| sens | HFpEFmeta | GCST90274774 | CD6 | 8 | 305.983646820265 | 20.4427642632771 | empirical_F_min | 0.0110857650302081 | 26743 | 456520 | 0.0714 | 0.1261 | 0.3531 | 0.6335 | 0.8434 | 0.948 | 1.18712444319783 |
| sens | HFpEFmeta | GCST90274774 | CD6 | 8 | 305.983646820265 | 20.4427642632771 | scenario_1% | 0.01 | 26743 | 456520 | 0.068 | 0.1178 | 0.324 | 0.5892 | 0.805 | 0.9259 | 1.19853882461236 |
| sens | HFpEFmeta | GCST90274774 | CD6 | 8 | 305.983646820265 | 20.4427642632771 | scenario_2% | 0.02 | 26743 | 456520 | 0.0975 | 0.1934 | 0.566 | 0.871 | 0.9787 | 0.9979 | 1.13461769202034 |
| sens | HFpEFmeta | GCST90274774 | CD6 | 8 | 305.983646820265 | 20.4427642632771 | scenario_5% | 0.05 | 26743 | 456520 | 0.1814 | 0.4093 | 0.9196 | 0.9983 | 1 | 1 | 1.08245219126851 |
| main | HFpEFmeta | GCST90274775 | CDCP1 | 5 | 155.06966488374 | 49.4839476813318 | empirical_F_mean | 0.0520819974563312 | 26743 | 456520 | 0.1871 | 0.4232 | 0.9295 | 0.9988 | 1 | 1 | 1.08070394652772 |
| sens | HFpEFmeta | GCST90274775 | CDCP1 | 17 | 61.7619933778931 | 20.1307071814551 | empirical_F_mean | 0.0709727443157577 | 26743 | 456520 | 0.2391 | 0.5407 | 0.9797 | 0.9999 | 1 | 1 | 1.06864864888985 |
| main | HFpEFmeta | GCST90274775 | CDCP1 | 5 | 155.06966488374 | 49.4839476813318 | empirical_F_min | 0.0167384911611307 | 26743 | 456520 | 0.0881 | 0.1689 | 0.4941 | 0.8073 | 0.9543 | 0.9928 | 1.14846047813876 |
| sens | HFpEFmeta | GCST90274775 | CDCP1 | 17 | 61.7619933778931 | 20.1307071814551 | empirical_F_min | 0.0231981419414987 | 26743 | 456520 | 0.1066 | 0.2174 | 0.6293 | 0.9146 | 0.9902 | 0.9994 | 1.12417225003131 |
| main | HFpEFmeta | GCST90274775 | CDCP1 | 5 | 155.06966488374 | 49.4839476813318 | scenario_1% | 0.01 | 26743 | 456520 | 0.068 | 0.1178 | 0.324 | 0.5892 | 0.805 | 0.9259 | 1.19853882461236 |
| sens | HFpEFmeta | GCST90274775 | CDCP1 | 17 | 61.7619933778931 | 20.1307071814551 | scenario_1% | 0.01 | 26743 | 456520 | 0.068 | 0.1178 | 0.324 | 0.5892 | 0.805 | 0.9259 | 1.19853882461236 |
| main | HFpEFmeta | GCST90274775 | CDCP1 | 5 | 155.06966488374 | 49.4839476813318 | scenario_2% | 0.02 | 26743 | 456520 | 0.0975 | 0.1934 | 0.566 | 0.871 | 0.9787 | 0.9979 | 1.13461769202034 |
| sens | HFpEFmeta | GCST90274775 | CDCP1 | 17 | 61.7619933778931 | 20.1307071814551 | scenario_2% | 0.02 | 26743 | 456520 | 0.0975 | 0.1934 | 0.566 | 0.871 | 0.9787 | 0.9979 | 1.13461769202034 |
| main | HFpEFmeta | GCST90274775 | CDCP1 | 5 | 155.06966488374 | 49.4839476813318 | scenario_5% | 0.05 | 26743 | 456520 | 0.1814 | 0.4093 | 0.9196 | 0.9983 | 1 | 1 | 1.08245219126851 |
| sens | HFpEFmeta | GCST90274775 | CDCP1 | 17 | 61.7619933778931 | 20.1307071814551 | scenario_5% | 0.05 | 26743 | 456520 | 0.1814 | 0.4093 | 0.9196 | 0.9983 | 1 | 1 | 1.08245219126851 |
| sens | HFpEFmeta | GCST90274776 | CSF1 | 14 | 34.4548857054057 | 19.5915076592314 | empirical_F_mean | 0.0326665000915443 | 26743 | 456520 | 0.1332 | 0.2874 | 0.7757 | 0.9768 | 0.9992 | 1 | 1.10329583535083 |
| sens | HFpEFmeta | GCST90274776 | CSF1 | 14 | 34.4548857054057 | 19.5915076592314 | empirical_F_min | 0.0185933231059733 | 26743 | 456520 | 0.0935 | 0.1828 | 0.5359 | 0.8463 | 0.9703 | 0.9964 | 1.14010699460664 |
| sens | HFpEFmeta | GCST90274776 | CSF1 | 14 | 34.4548857054057 | 19.5915076592314 | scenario_1% | 0.01 | 26743 | 456520 | 0.068 | 0.1178 | 0.324 | 0.5892 | 0.805 | 0.9259 | 1.19853882461236 |
| sens | HFpEFmeta | GCST90274776 | CSF1 | 14 | 34.4548857054057 | 19.5915076592314 | scenario_2% | 0.02 | 26743 | 456520 | 0.0975 | 0.1934 | 0.566 | 0.871 | 0.9787 | 0.9979 | 1.13461769202034 |
| sens | HFpEFmeta | GCST90274776 | CSF1 | 14 | 34.4548857054057 | 19.5915076592314 | scenario_5% | 0.05 | 26743 | 456520 | 0.1814 | 0.4093 | 0.9196 | 0.9983 | 1 | 1 | 1.08245219126851 |
| main | HFpEFmeta | GCST90274777 | CST5 | 5 | 72.2269412408816 | 29.8674959437534 | empirical_F_mean | 0.0243940266275152 | 26743 | 456520 | 0.11 | 0.2263 | 0.6511 | 0.9271 | 0.9928 | 0.9996 | 1.12083756783167 |
| sens | HFpEFmeta | GCST90274777 | CST5 | 23 | 32.9520974486141 | 19.5588176949018 | empirical_F_mean | 0.0513308974059651 | 26743 | 456520 | 0.1851 | 0.4182 | 0.9261 | 0.9986 | 1 | 1 | 1.08132192680266 |
| main | HFpEFmeta | GCST90274777 | CST5 | 5 | 72.2269412408816 | 29.8674959437534 | empirical_F_min | 0.0101164354550535 | 26743 | 456520 | 0.0684 | 0.1187 | 0.3271 | 0.5941 | 0.8094 | 0.9286 | 1.19721698218782 |
| sens | HFpEFmeta | GCST90274777 | CST5 | 23 | 32.9520974486141 | 19.5588176949018 | empirical_F_min | 0.0304952725703219 | 26743 | 456520 | 0.1271 | 0.2715 | 0.7472 | 0.9684 | 0.9985 | 1 | 1.10716334940011 |
| main | HFpEFmeta | GCST90274777 | CST5 | 5 | 72.2269412408816 | 29.8674959437534 | scenario_1% | 0.01 | 26743 | 456520 | 0.068 | 0.1178 | 0.324 | 0.5892 | 0.805 | 0.9259 | 1.19853882461236 |
| sens | HFpEFmeta | GCST90274777 | CST5 | 23 | 32.9520974486141 | 19.5588176949018 | scenario_1% | 0.01 | 26743 | 456520 | 0.068 | 0.1178 | 0.324 | 0.5892 | 0.805 | 0.9259 | 1.19853882461236 |
| main | HFpEFmeta | GCST90274777 | CST5 | 5 | 72.2269412408816 | 29.8674959437534 | scenario_2% | 0.02 | 26743 | 456520 | 0.0975 | 0.1934 | 0.566 | 0.871 | 0.9787 | 0.9979 | 1.13461769202034 |
| sens | HFpEFmeta | GCST90274777 | CST5 | 23 | 32.9520974486141 | 19.5588176949018 | scenario_2% | 0.02 | 26743 | 456520 | 0.0975 | 0.1934 | 0.566 | 0.871 | 0.9787 | 0.9979 | 1.13461769202034 |
| main | HFpEFmeta | GCST90274777 | CST5 | 5 | 72.2269412408816 | 29.8674959437534 | scenario_5% | 0.05 | 26743 | 456520 | 0.1814 | 0.4093 | 0.9196 | 0.9983 | 1 | 1 | 1.08245219126851 |
| sens | HFpEFmeta | GCST90274777 | CST5 | 23 | 32.9520974486141 | 19.5588176949018 | scenario_5% | 0.05 | 26743 | 456520 | 0.1814 | 0.4093 | 0.9196 | 0.9983 | 1 | 1 | 1.08245219126851 |
| main | HFpEFmeta | GCST90274778 | CX3CL1 | 3 | 38.7440487403356 | 31.3185322359396 | empirical_F_mean | 0.0078690786217312 | 26743 | 456520 | 0.0614 | 0.1014 | 0.2655 | 0.4915 | 0.7057 | 0.8556 | 1.22842065525474 |
| sens | HFpEFmeta | GCST90274778 | CX3CL1 | 16 | 26.4925434548713 | 19.6870388740778 | empirical_F_mean | 0.0287211376114374 | 26743 | 456520 | 0.1221 | 0.2584 | 0.7218 | 0.9595 | 0.9976 | 0.9999 | 1.11066198351564 |
| main | HFpEFmeta | GCST90274778 | CX3CL1 | 3 | 38.7440487403356 | 31.3185322359396 | empirical_F_min | 0.0063641244685377 | 26743 | 456520 | 0.0564 | 0.0897 | 0.2234 | 0.4143 | 0.6137 | 0.7753 | 1.25954806216847 |
| sens | HFpEFmeta | GCST90274778 | CX3CL1 | 16 | 26.4925434548713 | 19.6870388740778 | empirical_F_min | 0.0213529897397611 | 26743 | 456520 | 0.1013 | 0.2035 | 0.5937 | 0.8914 | 0.9847 | 0.9987 | 1.12989346670663 |
| main | HFpEFmeta | GCST90274778 | CX3CL1 | 3 | 38.7440487403356 | 31.3185322359396 | scenario_1% | 0.01 | 26743 | 456520 | 0.068 | 0.1178 | 0.324 | 0.5892 | 0.805 | 0.9259 | 1.19853882461236 |
| sens | HFpEFmeta | GCST90274778 | CX3CL1 | 16 | 26.4925434548713 | 19.6870388740778 | scenario_1% | 0.01 | 26743 | 456520 | 0.068 | 0.1178 | 0.324 | 0.5892 | 0.805 | 0.9259 | 1.19853882461236 |
| main | HFpEFmeta | GCST90274778 | CX3CL1 | 3 | 38.7440487403356 | 31.3185322359396 | scenario_2% | 0.02 | 26743 | 456520 | 0.0975 | 0.1934 | 0.566 | 0.871 | 0.9787 | 0.9979 | 1.13461769202034 |
| sens | HFpEFmeta | GCST90274778 | CX3CL1 | 16 | 26.4925434548713 | 19.6870388740778 | scenario_2% | 0.02 | 26743 | 456520 | 0.0975 | 0.1934 | 0.566 | 0.871 | 0.9787 | 0.9979 | 1.13461769202034 |
| main | HFpEFmeta | GCST90274778 | CX3CL1 | 3 | 38.7440487403356 | 31.3185322359396 | scenario_5% | 0.05 | 26743 | 456520 | 0.1814 | 0.4093 | 0.9196 | 0.9983 | 1 | 1 | 1.08245219126851 |
| sens | HFpEFmeta | GCST90274778 | CX3CL1 | 16 | 26.4925434548713 | 19.6870388740778 | scenario_5% | 0.05 | 26743 | 456520 | 0.1814 | 0.4093 | 0.9196 | 0.9983 | 1 | 1 | 1.08245219126851 |
| sens | HFpEFmeta | GCST90274779 | CXCL1 | 10 | 74.2515634905435 | 19.8594595051379 | empirical_F_mean | 0.0501487923342016 | 26743 | 456520 | 0.1818 | 0.4103 | 0.9204 | 0.9983 | 1 | 1 | 1.08232351912698 |
| sens | HFpEFmeta | GCST90274779 | CXCL1 | 10 | 74.2515634905435 | 19.8594595051379 | empirical_F_min | 0.0134623432114802 | 26743 | 456520 | 0.0785 | 0.1441 | 0.4146 | 0.7177 | 0.9052 | 0.9768 | 1.16762267579721 |
| sens | HFpEFmeta | GCST90274779 | CXCL1 | 10 | 74.2515634905435 | 19.8594595051379 | scenario_1% | 0.01 | 26743 | 456520 | 0.068 | 0.1178 | 0.324 | 0.5892 | 0.805 | 0.9259 | 1.19853882461236 |
| sens | HFpEFmeta | GCST90274779 | CXCL1 | 10 | 74.2515634905435 | 19.8594595051379 | scenario_2% | 0.02 | 26743 | 456520 | 0.0975 | 0.1934 | 0.566 | 0.871 | 0.9787 | 0.9979 | 1.13461769202034 |
| sens | HFpEFmeta | GCST90274779 | CXCL1 | 10 | 74.2515634905435 | 19.8594595051379 | scenario_5% | 0.05 | 26743 | 456520 | 0.1814 | 0.4093 | 0.9196 | 0.9983 | 1 | 1 | 1.08245219126851 |
| sens | HFpEFmeta | GCST90274780 | CXCL10 | 9 | 25.2022885043302 | 20.3226456815817 | empirical_F_mean | 0.0153701624538726 | 26743 | 456520 | 0.0841 | 0.1585 | 0.4617 | 0.7733 | 0.9377 | 0.9882 | 1.15565146271545 |
| sens | HFpEFmeta | GCST90274780 | CXCL10 | 9 | 25.2022885043302 | 20.3226456815817 | empirical_F_min | 0.0123983060516763 | 26743 | 456520 | 0.0753 | 0.1361 | 0.3874 | 0.6821 | 0.8809 | 0.9666 | 1.17558849330033 |
| sens | HFpEFmeta | GCST90274780 | CXCL10 | 9 | 25.2022885043302 | 20.3226456815817 | scenario_1% | 0.01 | 26743 | 456520 | 0.068 | 0.1178 | 0.324 | 0.5892 | 0.805 | 0.9259 | 1.19853882461236 |
| sens | HFpEFmeta | GCST90274780 | CXCL10 | 9 | 25.2022885043302 | 20.3226456815817 | scenario_2% | 0.02 | 26743 | 456520 | 0.0975 | 0.1934 | 0.566 | 0.871 | 0.9787 | 0.9979 | 1.13461769202034 |
| sens | HFpEFmeta | GCST90274780 | CXCL10 | 9 | 25.2022885043302 | 20.3226456815817 | scenario_5% | 0.05 | 26743 | 456520 | 0.1814 | 0.4093 | 0.9196 | 0.9983 | 1 | 1 | 1.08245219126851 |
| sens | HFpEFmeta | GCST90274781 | CXCL11 | 16 | 35.6122933278302 | 19.7368986831497 | empirical_F_mean | 0.0385842126626471 | 26743 | 456520 | 0.1497 | 0.3301 | 0.8398 | 0.9902 | 0.9998 | 1 | 1.09454134257632 |

| analysis | outcome | gcst | gene | n_iv | mean_F | min_F | R2_source | R2_used | case_n | ctrl_n | power_OR1.03 | power_OR1.05 | power_OR1.10 | power_OR1.15 | power_OR1.20 | power_OR1.25 | OR_at_80pct |
|---|---|---|---|---|---|---|---|---|---|---|---|---|---|---|---|---|---|
| sens | HFpEFmeta | GCST90274781 | CXCL11 | 16 | 35.6122933278302 | 19.7368986831497 | empirical_F_min | 0.0214069964167125 | 26743 | 456520 | 0.1015 | 0.2039 | 0.5948 | 0.8922 | 0.9849 | 0.9988 | 1.1297148661303 |
| sens | HFpEFmeta | GCST90274781 | CXCL11 | 16 | 35.6122933278302 | 19.7368986831497 | scenario_1% | 0.01 | 26743 | 456520 | 0.068 | 0.1178 | 0.324 | 0.5892 | 0.805 | 0.9259 | 1.19853882461236 |
| sens | HFpEFmeta | GCST90274781 | CXCL11 | 16 | 35.6122933278302 | 19.7368986831497 | scenario_2% | 0.02 | 26743 | 456520 | 0.0975 | 0.1934 | 0.566 | 0.871 | 0.9787 | 0.9979 | 1.13461769202034 |
| sens | HFpEFmeta | GCST90274781 | CXCL11 | 16 | 35.6122933278302 | 19.7368986831497 | scenario_5% | 0.05 | 26743 | 456520 | 0.1814 | 0.4093 | 0.9196 | 0.9983 | 1 | 1 | 1.08245219126851 |
| main | HFpEFmeta | GCST90274782 | CXCL5 | 3 | 298.842813701909 | 52.655489809336 | empirical_F_mean | 0.0596459195414155 | 26743 | 456520 | 0.208 | 0.4722 | 0.9566 | 0.9996 | 1 | 1 | 1.07516834304959 |
| sens | HFpEFmeta | GCST90274782 | CXCL5 | 10 | 104.906917588719 | 19.6788964893437 | empirical_F_mean | 0.0707067302985873 | 26743 | 456520 | 0.2384 | 0.5391 | 0.9793 | 0.9999 | 1 | 1 | 1.06878300604109 |
| main | HFpEFmeta | GCST90274782 | CXCL5 | 3 | 298.842813701909 | 52.655489809336 | empirical_F_min | 0.0106844876796007 | 26743 | 456520 | 0.0701 | 0.123 | 0.3424 | 0.6176 | 0.8301 | 0.9407 | 1.19111664298401 |
| sens | HFpEFmeta | GCST90274782 | CXCL5 | 10 | 104.906917588719 | 19.6788964893437 | empirical_F_min | 0.013340106321069 | 26743 | 456520 | 0.0781 | 0.1432 | 0.4115 | 0.7138 | 0.9026 | 0.9758 | 1.16848440771566 |
| main | HFpEFmeta | GCST90274782 | CXCL5 | 3 | 298.842813701909 | 52.655489809336 | scenario_1% | 0.01 | 26743 | 456520 | 0.068 | 0.1178 | 0.324 | 0.5892 | 0.805 | 0.9259 | 1.19853882461236 |
| sens | HFpEFmeta | GCST90274782 | CXCL5 | 10 | 104.906917588719 | 19.6788964893437 | scenario_1% | 0.01 | 26743 | 456520 | 0.068 | 0.1178 | 0.324 | 0.5892 | 0.805 | 0.9259 | 1.19853882461236 |
| main | HFpEFmeta | GCST90274782 | CXCL5 | 3 | 298.842813701909 | 52.655489809336 | scenario_2% | 0.02 | 26743 | 456520 | 0.0975 | 0.1934 | 0.566 | 0.871 | 0.9787 | 0.9979 | 1.13461769202034 |
| sens | HFpEFmeta | GCST90274782 | CXCL5 | 10 | 104.906917588719 | 19.6788964893437 | scenario_2% | 0.02 | 26743 | 456520 | 0.0975 | 0.1934 | 0.566 | 0.871 | 0.9787 | 0.9979 | 1.13461769202034 |
| main | HFpEFmeta | GCST90274782 | CXCL5 | 3 | 298.842813701909 | 52.655489809336 | scenario_5% | 0.05 | 26743 | 456520 | 0.1814 | 0.4093 | 0.9196 | 0.9983 | 1 | 1 | 1.08245219126851 |
| sens | HFpEFmeta | GCST90274782 | CXCL5 | 10 | 104.906917588719 | 19.6788964893437 | scenario_5% | 0.05 | 26743 | 456520 | 0.1814 | 0.4093 | 0.9196 | 0.9983 | 1 | 1 | 1.08245219126851 |
| sens | HFpEFmeta | GCST90274783 | CXCL6 | 7 | 24.954107839007 | 19.5275116257295 | empirical_F_mean | 0.0118370466965306 | 26743 | 456520 | 0.0736 | 0.1318 | 0.3728 | 0.662 | 0.866 | 0.9596 | 1.18026150812544 |
| sens | HFpEFmeta | GCST90274783 | CXCL6 | 7 | 24.954107839007 | 19.5275116257295 | empirical_F_min | 0.009266334030315 | 26743 | 456520 | 0.0658 | 0.1122 | 0.304 | 0.5572 | 0.7746 | 0.9063 | 1.20750481962252 |
| sens | HFpEFmeta | GCST90274783 | CXCL6 | 7 | 24.954107839007 | 19.5275116257295 | scenario_1% | 0.01 | 26743 | 456520 | 0.068 | 0.1178 | 0.324 | 0.5892 | 0.805 | 0.9259 | 1.19853882461236 |
| sens | HFpEFmeta | GCST90274783 | CXCL6 | 7 | 24.954107839007 | 19.5275116257295 | scenario_2% | 0.02 | 26743 | 456520 | 0.0975 | 0.1934 | 0.566 | 0.871 | 0.9787 | 0.9979 | 1.13461769202034 |
| sens | HFpEFmeta | GCST90274783 | CXCL6 | 7 | 24.954107839007 | 19.5275116257295 | scenario_5% | 0.05 | 26743 | 456520 | 0.1814 | 0.4093 | 0.9196 | 0.9983 | 1 | 1 | 1.08245219126851 |
| sens | HFpEFmeta | GCST90274817 | CXCL8 | 15 | 25.1558662366469 | 19.6224093159788 | empirical_F_mean | 0.0255698318138 | 26743 | 456520 | 0.1133 | 0.235 | 0.6716 | 0.9377 | 0.9946 | 0.9998 | 1.11780328307294 |
| sens | HFpEFmeta | GCST90274817 | CXCL8 | 15 | 25.1558662366469 | 19.6224093159788 | empirical_F_min | 0.019952797839633 | 26743 | 456520 | 0.0973 | 0.193 | 0.565 | 0.8703 | 0.9785 | 0.9978 | 1.1347917354744 |
| sens | HFpEFmeta | GCST90274817 | CXCL8 | 15 | 25.1558662366469 | 19.6224093159788 | scenario_1% | 0.01 | 26743 | 456520 | 0.068 | 0.1178 | 0.324 | 0.5892 | 0.805 | 0.9259 | 1.19853882461236 |
| sens | HFpEFmeta | GCST90274817 | CXCL8 | 15 | 25.1558662366469 | 19.6224093159788 | scenario_2% | 0.02 | 26743 | 456520 | 0.0975 | 0.1934 | 0.566 | 0.871 | 0.9787 | 0.9979 | 1.13461769202034 |
| sens | HFpEFmeta | GCST90274817 | CXCL8 | 15 | 25.1558662366469 | 19.6224093159788 | scenario_5% | 0.05 | 26743 | 456520 | 0.1814 | 0.4093 | 0.9196 | 0.9983 | 1 | 1 | 1.08245219126851 |
| sens | HFpEFmeta | GCST90274784 | CXCL9 | 15 | 21.9591768100578 | 19.5374461678513 | empirical_F_mean | 0.0223253736982403 | 26743 | 456520 | 0.1041 | 0.2108 | 0.6128 | 0.9043 | 0.9879 | 0.9991 | 1.12678420506373 |
| sens | HFpEFmeta | GCST90274784 | CXCL9 | 15 | 21.9591768100578 | 19.5374461678513 | empirical_F_min | 0.0198665185637244 | 26743 | 456520 | 0.0971 | 0.1924 | 0.5632 | 0.8688 | 0.9781 | 0.9978 | 1.13511157935528 |
| sens | HFpEFmeta | GCST90274784 | CXCL9 | 15 | 21.9591768100578 | 19.5374461678513 | scenario_1% | 0.01 | 26743 | 456520 | 0.068 | 0.1178 | 0.324 | 0.5892 | 0.805 | 0.9259 | 1.19853882461236 |
| sens | HFpEFmeta | GCST90274784 | CXCL9 | 15 | 21.9591768100578 | 19.5374461678513 | scenario_2% | 0.02 | 26743 | 456520 | 0.0975 | 0.1934 | 0.566 | 0.871 | 0.9787 | 0.9979 | 1.13461769202034 |
| sens | HFpEFmeta | GCST90274784 | CXCL9 | 15 | 21.9591768100578 | 19.5374461678513 | scenario_5% | 0.05 | 26743 | 456520 | 0.1814 | 0.4093 | 0.9196 | 0.9983 | 1 | 1 | 1.08245219126851 |
| sens | HFpEFmeta | GCST90274785 | DNER | 9 | 22.19767556694 | 20.25 | empirical_F_mean | 0.0135404909501311 | 26743 | 456520 | 0.0787 | 0.1447 | 0.4166 | 0.7202 | 0.9068 | 0.9774 | 1.16707845975095 |
| sens | HFpEFmeta | GCST90274785 | DNER | 9 | 22.19767556694 | 20.25 | empirical_F_min | 0.0123540476876409 | 26743 | 456520 | 0.0752 | 0.1357 | 0.3863 | 0.6806 | 0.8798 | 0.9661 | 1.17594420524723 |
| sens | HFpEFmeta | GCST90274785 | DNER | 9 | 22.19767556694 | 20.25 | scenario_1% | 0.01 | 26743 | 456520 | 0.068 | 0.1178 | 0.324 | 0.5892 | 0.805 | 0.9259 | 1.19853882461236 |
| sens | HFpEFmeta | GCST90274785 | DNER | 9 | 22.19767556694 | 20.25 | scenario_2% | 0.02 | 26743 | 456520 | 0.0975 | 0.1934 | 0.566 | 0.871 | 0.9787 | 0.9979 | 1.13461769202034 |
| sens | HFpEFmeta | GCST90274785 | DNER | 9 | 22.19767556694 | 20.25 | scenario_5% | 0.05 | 26743 | 456520 | 0.1814 | 0.4093 | 0.9196 | 0.9983 | 1 | 1 | 1.08245219126851 |
| sens | HFpEFmeta | GCST90274758 | EIF4EBP1 | 6 | 41.9194469442624 | 19.6600213599146 | empirical_F_mean | 0.0170243707209055 | 26743 | 456520 | 0.0889 | 0.171 | 0.5007 | 0.8138 | 0.9572 | 0.9935 | 1.14707743935176 |
| sens | HFpEFmeta | GCST90274758 | EIF4EBP1 | 6 | 41.9194469442624 | 19.6600213599146 | empirical_F_min | 0.0079963968793129 | 26743 | 456520 | 0.0618 | 0.1024 | 0.2691 | 0.4977 | 0.7126 | 0.8611 | 1.22625796829727 |
| sens | HFpEFmeta | GCST90274758 | EIF4EBP1 | 6 | 41.9194469442624 | 19.6600213599146 | scenario_1% | 0.01 | 26743 | 456520 | 0.068 | 0.1178 | 0.324 | 0.5892 | 0.805 | 0.9259 | 1.19853882461236 |
| sens | HFpEFmeta | GCST90274758 | EIF4EBP1 | 6 | 41.9194469442624 | 19.6600213599146 | scenario_2% | 0.02 | 26743 | 456520 | 0.0975 | 0.1934 | 0.566 | 0.871 | 0.9787 | 0.9979 | 1.13461769202034 |
| sens | HFpEFmeta | GCST90274758 | EIF4EBP1 | 6 | 41.9194469442624 | 19.6600213599146 | scenario_5% | 0.05 | 26743 | 456520 | 0.1814 | 0.4093 | 0.9196 | 0.9983 | 1 | 1 | 1.08245219126851 |
| sens | HFpEFmeta | GCST90274787 | FGF19 | 8 | 30.7206809463769 | 19.8767361111111 | empirical_F_mean | 0.0166477069425431 | 26743 | 456520 | 0.0878 | 0.1682 | 0.492 | 0.8052 | 0.9534 | 0.9926 | 1.14890771532935 |
| sens | HFpEFmeta | GCST90274787 | FGF19 | 8 | 30.7206809463769 | 19.8767361111111 | empirical_F_min | 0.010779231126548 | 26743 | 456520 | 0.0704 | 0.1237 | 0.3449 | 0.6214 | 0.8333 | 0.9425 | 1.1901517242285 |
| sens | HFpEFmeta | GCST90274787 | FGF19 | 8 | 30.7206809463769 | 19.8767361111111 | scenario_1% | 0.01 | 26743 | 456520 | 0.068 | 0.1178 | 0.324 | 0.5892 | 0.805 | 0.9259 | 1.19853882461236 |
| sens | HFpEFmeta | GCST90274787 | FGF19 | 8 | 30.7206809463769 | 19.8767361111111 | scenario_2% | 0.02 | 26743 | 456520 | 0.0975 | 0.1934 | 0.566 | 0.871 | 0.9787 | 0.9979 | 1.13461769202034 |
| sens | HFpEFmeta | GCST90274787 | FGF19 | 8 | 30.7206809463769 | 19.8767361111111 | scenario_5% | 0.05 | 26743 | 456520 | 0.1814 | 0.4093 | 0.9196 | 0.9983 | 1 | 1 | 1.08245219126851 |
| main | HFpEFmeta | GCST90274788 | FGF21 | 3 | 79.230514290957 | 30.5124716553288 | empirical_F_mean | 0.0160480618165742 | 26743 | 456520 | 0.0861 | 0.1637 | 0.4779 | 0.7907 | 0.9466 | 0.9908 | 1.15196411561364 |
| sens | HFpEFmeta | GCST90274788 | FGF21 | 9 | 40.6148637231968 | 19.5613260663934 | empirical_F_mean | 0.0247440129510453 | 26743 | 456520 | 0.111 | 0.2289 | 0.6573 | 0.9304 | 0.9934 | 0.9997 | 1.11991045211386 |
| main | HFpEFmeta | GCST90274788 | FGF21 | 3 | 79.230514290957 | 30.5124716553288 | empirical_F_min | 0.0062006663934572 | 26743 | 456520 | 0.0559 | 0.0884 | 0.2188 | 0.4055 | 0.6025 | 0.7647 | 1.26371588933998 |
| sens | HFpEFmeta | GCST90274788 | FGF21 | 9 | 40.6148637231968 | 19.5613260663934 | empirical_F_min | 0.0119344610855837 | 26743 | 456520 | 0.0739 | 0.1325 | 0.3754 | 0.6655 | 0.8687 | 0.9609 | 1.1794243968545 |
| main | HFpEFmeta | GCST90274788 | FGF21 | 3 | 79.230514290957 | 30.5124716553288 | scenario_1% | 0.01 | 26743 | 456520 | 0.068 | 0.1178 | 0.324 | 0.5892 | 0.805 | 0.9259 | 1.19853882461236 |
| sens | HFpEFmeta | GCST90274788 | FGF21 | 9 | 40.6148637231968 | 19.5613260663934 | scenario_1% | 0.01 | 26743 | 456520 | 0.068 | 0.1178 | 0.324 | 0.5892 | 0.805 | 0.9259 | 1.19853882461236 |
| main | HFpEFmeta | GCST90274788 | FGF21 | 3 | 79.230514290957 | 30.5124716553288 | scenario_2% | 0.02 | 26743 | 456520 | 0.0975 | 0.1934 | 0.566 | 0.871 | 0.9787 | 0.9979 | 1.13461769202034 |
| sens | HFpEFmeta | GCST90274788 | FGF21 | 9 | 40.6148637231968 | 19.5613260663934 | scenario_2% | 0.02 | 26743 | 456520 | 0.0975 | 0.1934 | 0.566 | 0.871 | 0.9787 | 0.9979 | 1.13461769202034 |
| main | HFpEFmeta | GCST90274788 | FGF21 | 3 | 79.230514290957 | 30.5124716553288 | scenario_5% | 0.05 | 26743 | 456520 | 0.1814 | 0.4093 | 0.9196 | 0.9983 | 1 | 1 | 1.08245219126851 |
| sens | HFpEFmeta | GCST90274788 | FGF21 | 9 | 40.6148637231968 | 19.5613260663934 | scenario_5% | 0.05 | 26743 | 456520 | 0.1814 | 0.4093 | 0.9196 | 0.9983 | 1 | 1 | 1.08245219126851 |
| sens | HFpEFmeta | GCST90274789 | FGF23 | 11 | 26.6937069441501 | 19.6020421436004 | empirical_F_mean | 0.0198954448283925 | 26743 | 456520 | 0.0972 | 0.1926 | 0.5638 | 0.8693 | 0.9782 | 0.9978 | 1.13500409919485 |
| sens | HFpEFmeta | GCST90274789 | FGF23 | 11 | 26.6937069441501 | 19.6020421436004 | empirical_F_min | 0.0146168845230231 | 26743 | 456520 | 0.0819 | 0.1529 | 0.4434 | 0.7525 | 0.9264 | 0.9845 | 1.16007232997742 |
| sens | HFpEFmeta | GCST90274789 | FGF23 | 11 | 26.6937069441501 | 19.6020421436004 | scenario_1% | 0.01 | 26743 | 456520 | 0.068 | 0.1178 | 0.324 | 0.5892 | 0.805 | 0.9259 | 1.19853882461236 |
| sens | HFpEFmeta | GCST90274789 | FGF23 | 11 | 26.6937069441501 | 19.6020421436004 | scenario_2% | 0.02 | 26743 | 456520 | 0.0975 | 0.1934 | 0.566 | 0.871 | 0.9787 | 0.9979 | 1.13461769202034 |
| sens | HFpEFmeta | GCST90274789 | FGF23 | 11 | 26.6937069441501 | 19.6020421436004 | scenario_5% | 0.05 | 26743 | 456520 | 0.1814 | 0.4093 | 0.9196 | 0.9983 | 1 | 1 | 1.08245219126851 |
| main | HFpEFmeta | GCST90274790 | FGF5 | 3 | 598.027828072021 | 33.1336513129144 | empirical_F_mean | 0.117030673677629 | 26743 | 456520 | 0.3617 | 0.7543 | 0.9993 | 1 | 1 | 1 | 1.05298385956717 |
| sens | HFpEFmeta | GCST90274790 | FGF5 | 15 | 137.040837207838 | 19.5350504049881 | empirical_F_mean | 0.13824782517065 | 26743 | 456520 | 0.4152 | 0.8208 | 0.9999 | 1 | 1 | 1 | 1.04863016134868 |
| main | HFpEFmeta | GCST90274790 | FGF5 | 3 | 598.027828072021 | 33.1336513129144 | empirical_F_min | 0.0067321404794669 | 26743 | 456520 | 0.0577 | 0.0926 | 0.2338 | 0.4337 | 0.638 | 0.7979 | 1.25082013664477 |

| analysis | outcome | gcst | gene | n_iv | mean_F | min_F | R2_source | R2_used | case_n | ctrl_n | power_OR1.03 | power_OR1.05 | power_OR1.10 | power_OR1.15 | power_OR1.20 | power_OR1.25 | OR_at_80pct |
|---|---|---|---|---|---|---|---|---|---|---|---|---|---|---|---|---|---|
| sens | HFpEFmeta | GCST90274790 | FGF5 | 15 | 137.040837207838 | 19.5350504049881 | empirical_F_min | 0.0198640856747161 | 26743 | 456520 | 0.0971 | 0.1924 | 0.5632 | 0.8688 | 0.978 | 0.9978 | 1.1351206306063 |
| main | HFpEFmeta | GCST90274790 | FGF5 | 3 | 598.027828072021 | 33.1336513129144 | scenario_1% | 0.01 | 26743 | 456520 | 0.068 | 0.1178 | 0.324 | 0.5892 | 0.805 | 0.9259 | 1.19853882461236 |
| sens | HFpEFmeta | GCST90274790 | FGF5 | 15 | 137.040837207838 | 19.5350504049881 | scenario_1% | 0.01 | 26743 | 456520 | 0.068 | 0.1178 | 0.324 | 0.5892 | 0.805 | 0.9259 | 1.19853882461236 |
| main | HFpEFmeta | GCST90274790 | FGF5 | 3 | 598.027828072021 | 33.1336513129144 | scenario_2% | 0.02 | 26743 | 456520 | 0.0975 | 0.1934 | 0.566 | 0.871 | 0.9787 | 0.9979 | 1.13461769202034 |
| sens | HFpEFmeta | GCST90274790 | FGF5 | 15 | 137.040837207838 | 19.5350504049881 | scenario_2% | 0.02 | 26743 | 456520 | 0.0975 | 0.1934 | 0.566 | 0.871 | 0.9787 | 0.9979 | 1.13461769202034 |
| main | HFpEFmeta | GCST90274790 | FGF5 | 3 | 598.027828072021 | 33.1336513129144 | scenario_5% | 0.05 | 26743 | 456520 | 0.1814 | 0.4093 | 0.9196 | 0.9983 | 1 | 1 | 1.08245219126851 |
| sens | HFpEFmeta | GCST90274790 | FGF5 | 15 | 137.040837207838 | 19.5350504049881 | scenario_5% | 0.05 | 26743 | 456520 | 0.1814 | 0.4093 | 0.9196 | 0.9983 | 1 | 1 | 1.08245219126851 |
| main | HFpEFmeta | GCST90274791 | FLT3LG | 3 | 53.9002636506141 | 31.5861426596959 | empirical_F_mean | 0.010936147821135 | 26743 | 456520 | 0.0709 | 0.1249 | 0.3491 | 0.6276 | 0.8386 | 0.9454 | 1.18858435936751 |
| sens | HFpEFmeta | GCST90274791 | FLT3LG | 18 | 27.3157234666124 | 19.7488295184304 | empirical_F_mean | 0.0333134023020641 | 26743 | 456520 | 0.135 | 0.2921 | 0.7836 | 0.9788 | 0.9993 | 1 | 1.10222089930843 |
| main | HFpEFmeta | GCST90274791 | FLT3LG | 3 | 53.9002636506141 | 31.5861426596959 | empirical_F_min | 0.0064183882603753 | 26743 | 456520 | 0.0566 | 0.0901 | 0.2249 | 0.4172 | 0.6174 | 0.7788 | 1.2582059236789 |
| sens | HFpEFmeta | GCST90274791 | FLT3LG | 18 | 27.3157234666124 | 19.7488295184304 | empirical_F_min | 0.0240974094285302 | 26743 | 456520 | 0.1091 | 0.2241 | 0.6458 | 0.9241 | 0.9922 | 0.9996 | 1.12164004398756 |
| main | HFpEFmeta | GCST90274791 | FLT3LG | 3 | 53.9002636506141 | 31.5861426596959 | scenario_1% | 0.01 | 26743 | 456520 | 0.068 | 0.1178 | 0.324 | 0.5892 | 0.805 | 0.9259 | 1.19853882461236 |
| sens | HFpEFmeta | GCST90274791 | FLT3LG | 18 | 27.3157234666124 | 19.7488295184304 | scenario_1% | 0.01 | 26743 | 456520 | 0.068 | 0.1178 | 0.324 | 0.5892 | 0.805 | 0.9259 | 1.19853882461236 |
| main | HFpEFmeta | GCST90274791 | FLT3LG | 3 | 53.9002636506141 | 31.5861426596959 | scenario_2% | 0.02 | 26743 | 456520 | 0.0975 | 0.1934 | 0.566 | 0.871 | 0.9787 | 0.9979 | 1.13461769202034 |
| sens | HFpEFmeta | GCST90274791 | FLT3LG | 18 | 27.3157234666124 | 19.7488295184304 | scenario_2% | 0.02 | 26743 | 456520 | 0.0975 | 0.1934 | 0.566 | 0.871 | 0.9787 | 0.9979 | 1.13461769202034 |
| main | HFpEFmeta | GCST90274791 | FLT3LG | 3 | 53.9002636506141 | 31.5861426596959 | scenario_5% | 0.05 | 26743 | 456520 | 0.1814 | 0.4093 | 0.9196 | 0.9983 | 1 | 1 | 1.08245219126851 |
| sens | HFpEFmeta | GCST90274791 | FLT3LG | 18 | 27.3157234666124 | 19.7488295184304 | scenario_5% | 0.05 | 26743 | 456520 | 0.1814 | 0.4093 | 0.9196 | 0.9983 | 1 | 1 | 1.08245219126851 |
| sens | HFpEFmeta | GCST90274792 | GDNF | 7 | 32.4818477897067 | 19.7480476884631 | empirical_F_mean | 0.015399994180086 | 26743 | 456520 | 0.0842 | 0.1588 | 0.4624 | 0.7741 | 0.9381 | 0.9883 | 1.15548366856296 |
| sens | HFpEFmeta | GCST90274792 | GDNF | 7 | 32.4818477897067 | 19.7480476884631 | empirical_F_min | 0.0093708442804446 | 26743 | 456520 | 0.0661 | 0.113 | 0.3069 | 0.5618 | 0.7791 | 0.9094 | 1.20615523920652 |
| sens | HFpEFmeta | GCST90274792 | GDNF | 7 | 32.4818477897067 | 19.7480476884631 | scenario_1% | 0.01 | 26743 | 456520 | 0.068 | 0.1178 | 0.324 | 0.5892 | 0.805 | 0.9259 | 1.19853882461236 |
| sens | HFpEFmeta | GCST90274792 | GDNF | 7 | 32.4818477897067 | 19.7480476884631 | scenario_2% | 0.02 | 26743 | 456520 | 0.0975 | 0.1934 | 0.566 | 0.871 | 0.9787 | 0.9979 | 1.13461769202034 |
| sens | HFpEFmeta | GCST90274792 | GDNF | 7 | 32.4818477897067 | 19.7480476884631 | scenario_5% | 0.05 | 26743 | 456520 | 0.1814 | 0.4093 | 0.9196 | 0.9983 | 1 | 1 | 1.08245219126851 |
| sens | HFpEFmeta | GCST90274793 | HGF | 11 | 27.4905310957257 | 19.8051024246777 | empirical_F_mean | 0.0204882303637708 | 26743 | 456520 | 0.0989 | 0.1971 | 0.5762 | 0.8788 | 0.9811 | 0.9982 | 1.13285536754985 |
| sens | HFpEFmeta | GCST90274793 | HGF | 11 | 27.4905310957257 | 19.8051024246777 | empirical_F_min | 0.0147680995755324 | 26743 | 456520 | 0.0823 | 0.154 | 0.4471 | 0.7568 | 0.9288 | 0.9854 | 1.15915537903001 |
| sens | HFpEFmeta | GCST90274793 | HGF | 11 | 27.4905310957257 | 19.8051024246777 | scenario_1% | 0.01 | 26743 | 456520 | 0.068 | 0.1178 | 0.324 | 0.5892 | 0.805 | 0.9259 | 1.19853882461236 |
| sens | HFpEFmeta | GCST90274793 | HGF | 11 | 27.4905310957257 | 19.8051024246777 | scenario_2% | 0.02 | 26743 | 456520 | 0.0975 | 0.1934 | 0.566 | 0.871 | 0.9787 | 0.9979 | 1.13461769202034 |
| sens | HFpEFmeta | GCST90274793 | HGF | 11 | 27.4905310957257 | 19.8051024246777 | scenario_5% | 0.05 | 26743 | 456520 | 0.1814 | 0.4093 | 0.9196 | 0.9983 | 1 | 1 | 1.08245219126851 |
| sens | HFpEFmeta | GCST90274794 | IFNG | 8 | 21.5505516680608 | 19.5734063756028 | empirical_F_mean | 0.0116856218942493 | 26743 | 456520 | 0.0732 | 0.1306 | 0.3689 | 0.6564 | 0.8617 | 0.9575 | 1.18158566900444 |
| sens | HFpEFmeta | GCST90274794 | IFNG | 8 | 21.5505516680608 | 19.5734063756028 | empirical_F_min | 0.0106149524997209 | 26743 | 456520 | 0.0699 | 0.1225 | 0.3405 | 0.6148 | 0.8276 | 0.9393 | 1.19183397154414 |
| sens | HFpEFmeta | GCST90274794 | IFNG | 8 | 21.5505516680608 | 19.5734063756028 | scenario_1% | 0.01 | 26743 | 456520 | 0.068 | 0.1178 | 0.324 | 0.5892 | 0.805 | 0.9259 | 1.19853882461236 |
| sens | HFpEFmeta | GCST90274794 | IFNG | 8 | 21.5505516680608 | 19.5734063756028 | scenario_2% | 0.02 | 26743 | 456520 | 0.0975 | 0.1934 | 0.566 | 0.871 | 0.9787 | 0.9979 | 1.13461769202034 |
| sens | HFpEFmeta | GCST90274794 | IFNG | 8 | 21.5505516680608 | 19.5734063756028 | scenario_5% | 0.05 | 26743 | 456520 | 0.1814 | 0.4093 | 0.9196 | 0.9983 | 1 | 1 | 1.08245219126851 |
| sens | HFpEFmeta | GCST90274795 | IL10 | 11 | 23.6862406557295 | 19.9132613852785 | empirical_F_mean | 0.0176575079575185 | 26743 | 456520 | 0.0908 | 0.1758 | 0.5151 | 0.8275 | 0.9631 | 0.9949 | 1.14414422102037 |
| sens | HFpEFmeta | GCST90274795 | IL10 | 11 | 23.6862406557295 | 19.9132613852785 | empirical_F_min | 0.0148486417562825 | 26743 | 456520 | 0.0826 | 0.1546 | 0.4491 | 0.7591 | 0.93 | 0.9858 | 1.15867317374354 |
| sens | HFpEFmeta | GCST90274795 | IL10 | 11 | 23.6862406557295 | 19.9132613852785 | scenario_1% | 0.01 | 26743 | 456520 | 0.068 | 0.1178 | 0.324 | 0.5892 | 0.805 | 0.9259 | 1.19853882461236 |
| sens | HFpEFmeta | GCST90274795 | IL10 | 11 | 23.6862406557295 | 19.9132613852785 | scenario_2% | 0.02 | 26743 | 456520 | 0.0975 | 0.1934 | 0.566 | 0.871 | 0.9787 | 0.9979 | 1.13461769202034 |
| sens | HFpEFmeta | GCST90274795 | IL10 | 11 | 23.6862406557295 | 19.9132613852785 | scenario_5% | 0.05 | 26743 | 456520 | 0.1814 | 0.4093 | 0.9196 | 0.9983 | 1 | 1 | 1.08245219126851 |
| sens | HFpEFmeta | GCST90274796 | IL10RA | 11 | 20.8817233272793 | 19.5275116257295 | empirical_F_mean | 0.0155697687345295 | 26743 | 456520 | 0.0847 | 0.16 | 0.4665 | 0.7786 | 0.9405 | 0.989 | 1.15453873126605 |
| sens | HFpEFmeta | GCST90274796 | IL10RA | 11 | 20.8817233272793 | 19.5275116257295 | empirical_F_min | 0.014561382047638 | 26743 | 456520 | 0.0817 | 0.1524 | 0.442 | 0.7509 | 0.9254 | 0.9842 | 1.16041277962375 |
| sens | HFpEFmeta | GCST90274796 | IL10RA | 11 | 20.8817233272793 | 19.5275116257295 | scenario_1% | 0.01 | 26743 | 456520 | 0.068 | 0.1178 | 0.324 | 0.5892 | 0.805 | 0.9259 | 1.19853882461236 |
| sens | HFpEFmeta | GCST90274796 | IL10RA | 11 | 20.8817233272793 | 19.5275116257295 | scenario_2% | 0.02 | 26743 | 456520 | 0.0975 | 0.1934 | 0.566 | 0.871 | 0.9787 | 0.9979 | 1.13461769202034 |
| sens | HFpEFmeta | GCST90274796 | IL10RA | 11 | 20.8817233272793 | 19.5275116257295 | scenario_5% | 0.05 | 26743 | 456520 | 0.1814 | 0.4093 | 0.9196 | 0.9983 | 1 | 1 | 1.08245219126851 |
| sens | HFpEFmeta | GCST90274797 | IL10RB | 11 | 152.96531754425 | 20.2833470507545 | empirical_F_mean | 0.113041478907816 | 26743 | 456520 | 0.3515 | 0.7398 | 0.999 | 1 | 1 | 1 | 1.05393961214246 |
| sens | HFpEFmeta | GCST90274797 | IL10RB | 11 | 152.96531754425 | 20.2833470507545 | empirical_F_min | 0.0151242226243509 | 26743 | 456520 | 0.0834 | 0.1567 | 0.4558 | 0.7667 | 0.9342 | 0.9871 | 1.15705531158773 |
| sens | HFpEFmeta | GCST90274797 | IL10RB | 11 | 152.96531754425 | 20.2833470507545 | scenario_1% | 0.01 | 26743 | 456520 | 0.068 | 0.1178 | 0.324 | 0.5892 | 0.805 | 0.9259 | 1.19853882461236 |
| sens | HFpEFmeta | GCST90274797 | IL10RB | 11 | 152.96531754425 | 20.2833470507545 | scenario_2% | 0.02 | 26743 | 456520 | 0.0975 | 0.1934 | 0.566 | 0.871 | 0.9787 | 0.9979 | 1.13461769202034 |
| sens | HFpEFmeta | GCST90274797 | IL10RB | 11 | 152.96531754425 | 20.2833470507545 | scenario_5% | 0.05 | 26743 | 456520 | 0.1814 | 0.4093 | 0.9196 | 0.9983 | 1 | 1 | 1.08245219126851 |
| main | HFpEFmeta | GCST90274798 | IL12B | 8 | 247.64236639246 | 31.6832529843894 | empirical_F_mean | 0.132255422571667 | 26743 | 456520 | 0.4003 | 0.8038 | 0.9998 | 1 | 1 | 1 | 1.04975078235607 |
| sens | HFpEFmeta | GCST90274798 | IL12B | 18 | 123.299190660618 | 19.7698298700884 | empirical_F_mean | 0.149400251277768 | 26743 | 456520 | 0.4423 | 0.849 | 0.9999 | 1 | 1 | 1 | 1.04673050151104 |
| main | HFpEFmeta | GCST90274798 | IL12B | 8 | 247.64236639246 | 31.6832529843894 | empirical_F_min | 0.0171682106376726 | 26743 | 456520 | 0.0893 | 0.1721 | 0.504 | 0.817 | 0.9586 | 0.9939 | 1.14639570206775 |
| sens | HFpEFmeta | GCST90274798 | IL12B | 18 | 123.299190660618 | 19.7698298700884 | empirical_F_min | 0.0241229995970406 | 26743 | 456520 | 0.1092 | 0.2243 | 0.6463 | 0.9244 | 0.9923 | 0.9996 | 1.12157019280818 |
| main | HFpEFmeta | GCST90274798 | IL12B | 8 | 247.64236639246 | 31.6832529843894 | scenario_1% | 0.01 | 26743 | 456520 | 0.068 | 0.1178 | 0.324 | 0.5892 | 0.805 | 0.9259 | 1.19853882461236 |
| sens | HFpEFmeta | GCST90274798 | IL12B | 18 | 123.299190660618 | 19.7698298700884 | scenario_1% | 0.01 | 26743 | 456520 | 0.068 | 0.1178 | 0.324 | 0.5892 | 0.805 | 0.9259 | 1.19853882461236 |
| main | HFpEFmeta | GCST90274798 | IL12B | 8 | 247.64236639246 | 31.6832529843894 | scenario_2% | 0.02 | 26743 | 456520 | 0.0975 | 0.1934 | 0.566 | 0.871 | 0.9787 | 0.9979 | 1.13461769202034 |
| sens | HFpEFmeta | GCST90274798 | IL12B | 18 | 123.299190660618 | 19.7698298700884 | scenario_2% | 0.02 | 26743 | 456520 | 0.0975 | 0.1934 | 0.566 | 0.871 | 0.9787 | 0.9979 | 1.13461769202034 |
| main | HFpEFmeta | GCST90274798 | IL12B | 8 | 247.64236639246 | 31.6832529843894 | scenario_5% | 0.05 | 26743 | 456520 | 0.1814 | 0.4093 | 0.9196 | 0.9983 | 1 | 1 | 1.08245219126851 |
| sens | HFpEFmeta | GCST90274798 | IL12B | 18 | 123.299190660618 | 19.7698298700884 | scenario_5% | 0.05 | 26743 | 456520 | 0.1814 | 0.4093 | 0.9196 | 0.9983 | 1 | 1 | 1.08245219126851 |
| sens | HFpEFmeta | GCST90274799 | IL13 | 14 | 22.3082683523839 | 19.7158340255528 | empirical_F_mean | 0.0211677668144757 | 26743 | 456520 | 0.1008 | 0.2022 | 0.59 | 0.8888 | 0.984 | 0.9986 | 1.13051153526897 |
| sens | HFpEFmeta | GCST90274799 | IL13 | 14 | 22.3082683523839 | 19.7158340255528 | empirical_F_min | 0.0187111573638832 | 26743 | 456520 | 0.0938 | 0.1837 | 0.5385 | 0.8485 | 0.9711 | 0.9965 | 1.13962182252377 |
| sens | HFpEFmeta | GCST90274799 | IL13 | 14 | 22.3082683523839 | 19.7158340255528 | scenario_1% | 0.01 | 26743 | 456520 | 0.068 | 0.1178 | 0.324 | 0.5892 | 0.805 | 0.9259 | 1.19853882461236 |
| sens | HFpEFmeta | GCST90274799 | IL13 | 14 | 22.3082683523839 | 19.7158340255528 | scenario_2% | 0.02 | 26743 | 456520 | 0.0975 | 0.1934 | 0.566 | 0.871 | 0.9787 | 0.9979 | 1.13461769202034 |
| sens | HFpEFmeta | GCST90274799 | IL13 | 14 | 22.3082683523839 | 19.7158340255528 | scenario_5% | 0.05 | 26743 | 456520 | 0.1814 | 0.4093 | 0.9196 | 0.9983 | 1 | 1 | 1.08245219126851 |

| analysis | outcome | gcst | gene | n_iv | mean_F | min_F | R2_source | R2_used | case_n | ctrl_n | power_OR1.03 | power_OR1.05 | power_OR1.10 | power_OR1.15 | power_OR1.20 | power_OR1.25 | OR_at_80pct |
|---|---|---|---|---|---|---|---|---|---|---|---|---|---|---|---|---|---|
| sens | HFpEFmeta | GCST90274800 | IL15RA | 9 | 113.300591464324 | 20.1390413046792 | empirical_F_mean | 0.068688762271693 | 26743 | 456520 | 0.2328 | 0.5274 | 0.9763 | 0.9999 | 1 | 1 | 1.06982830363729 |
| sens | HFpEFmeta | GCST90274800 | IL15RA | 9 | 113.300591464324 | 20.1390413046792 | empirical_F_min | 0.0122864468152466 | 26743 | 456520 | 0.075 | 0.1352 | 0.3845 | 0.6782 | 0.8781 | 0.9653 | 1.17649160810906 |
| sens | HFpEFmeta | GCST90274800 | IL15RA | 9 | 113.300591464324 | 20.1390413046792 | scenario_1% | 0.01 | 26743 | 456520 | 0.068 | 0.1178 | 0.324 | 0.5892 | 0.805 | 0.9259 | 1.19853882461236 |
| sens | HFpEFmeta | GCST90274800 | IL15RA | 9 | 113.300591464324 | 20.1390413046792 | scenario_2% | 0.02 | 26743 | 456520 | 0.0975 | 0.1934 | 0.566 | 0.871 | 0.9787 | 0.9979 | 1.13461769202034 |
| sens | HFpEFmeta | GCST90274800 | IL15RA | 9 | 113.300591464324 | 20.1390413046792 | scenario_5% | 0.05 | 26743 | 456520 | 0.1814 | 0.4093 | 0.9196 | 0.9983 | 1 | 1 | 1.08245219126851 |
| sens | HFpEFmeta | GCST90274801 | IL17A | 9 | 22.4735485823832 | 19.8605860113422 | empirical_F_mean | 0.0137085160358624 | 26743 | 456520 | 0.0792 | 0.146 | 0.4208 | 0.7254 | 0.9101 | 0.9787 | 1.16592561637894 |
| sens | HFpEFmeta | GCST90274801 | IL17A | 9 | 22.4735485823832 | 19.8605860113422 | empirical_F_min | 0.0121167952381259 | 26743 | 456520 | 0.0745 | 0.1339 | 0.3801 | 0.6721 | 0.8736 | 0.9632 | 1.17788756640036 |
| sens | HFpEFmeta | GCST90274801 | IL17A | 9 | 22.4735485823832 | 19.8605860113422 | scenario_1% | 0.01 | 26743 | 456520 | 0.068 | 0.1178 | 0.324 | 0.5892 | 0.805 | 0.9259 | 1.19853882461236 |
| sens | HFpEFmeta | GCST90274801 | IL17A | 9 | 22.4735485823832 | 19.8605860113422 | scenario_2% | 0.02 | 26743 | 456520 | 0.0975 | 0.1934 | 0.566 | 0.871 | 0.9787 | 0.9979 | 1.13461769202034 |
| sens | HFpEFmeta | GCST90274801 | IL17A | 9 | 22.4735485823832 | 19.8605860113422 | scenario_5% | 0.05 | 26743 | 456520 | 0.1814 | 0.4093 | 0.9196 | 0.9983 | 1 | 1 | 1.08245219126851 |
| sens | HFpEFmeta | GCST90274802 | IL17C | 16 | 23.7400279582841 | 19.7291215006127 | empirical_F_mean | 0.0257418771686711 | 26743 | 456520 | 0.1138 | 0.2363 | 0.6745 | 0.9391 | 0.9948 | 0.9998 | 1.11737785573937 |
| sens | HFpEFmeta | GCST90274802 | IL17C | 16 | 23.7400279582841 | 19.7291215006127 | empirical_F_min | 0.0213985724256366 | 26743 | 456520 | 0.1015 | 0.2039 | 0.5946 | 0.8921 | 0.9848 | 0.9988 | 1.12974267684057 |
| sens | HFpEFmeta | GCST90274802 | IL17C | 16 | 23.7400279582841 | 19.7291215006127 | scenario_1% | 0.01 | 26743 | 456520 | 0.068 | 0.1178 | 0.324 | 0.5892 | 0.805 | 0.9259 | 1.19853882461236 |
| sens | HFpEFmeta | GCST90274802 | IL17C | 16 | 23.7400279582841 | 19.7291215006127 | scenario_2% | 0.02 | 26743 | 456520 | 0.0975 | 0.1934 | 0.566 | 0.871 | 0.9787 | 0.9979 | 1.13461769202034 |
| sens | HFpEFmeta | GCST90274802 | IL17C | 16 | 23.7400279582841 | 19.7291215006127 | scenario_5% | 0.05 | 26743 | 456520 | 0.1814 | 0.4093 | 0.9196 | 0.9983 | 1 | 1 | 1.08245219126851 |
| sens | HFpEFmeta | GCST90274803 | IL18 | 9 | 23.4320294620091 | 19.69140625 | empirical_F_mean | 0.014292246051285 | 26743 | 456520 | 0.081 | 0.1504 | 0.4354 | 0.7431 | 0.9209 | 0.9827 | 1.16209447641205 |
| sens | HFpEFmeta | GCST90274803 | IL18 | 9 | 23.4320294620091 | 19.69140625 | empirical_F_min | 0.0120137177066295 | 26743 | 456520 | 0.0742 | 0.1331 | 0.3775 | 0.6684 | 0.8709 | 0.9619 | 1.17875162661202 |
| sens | HFpEFmeta | GCST90274803 | IL18 | 9 | 23.4320294620091 | 19.69140625 | scenario_1% | 0.01 | 26743 | 456520 | 0.068 | 0.1178 | 0.324 | 0.5892 | 0.805 | 0.9259 | 1.19853882461236 |
| sens | HFpEFmeta | GCST90274803 | IL18 | 9 | 23.4320294620091 | 19.69140625 | scenario_2% | 0.02 | 26743 | 456520 | 0.0975 | 0.1934 | 0.566 | 0.871 | 0.9787 | 0.9979 | 1.13461769202034 |
| sens | HFpEFmeta | GCST90274803 | IL18 | 9 | 23.4320294620091 | 19.69140625 | scenario_5% | 0.05 | 26743 | 456520 | 0.1814 | 0.4093 | 0.9196 | 0.9983 | 1 | 1 | 1.08245219126851 |
| sens | HFpEFmeta | GCST90274804 | IL18R1 | 14 | 181.774031458346 | 19.7258501783591 | empirical_F_mean | 0.170636650055774 | 26743 | 456520 | 0.4918 | 0.8921 | 1 | 1 | 1 | 1 | 1.04365141097324 |
| sens | HFpEFmeta | GCST90274804 | IL18R1 | 14 | 181.774031458346 | 19.7258501783591 | empirical_F_min | 0.0187206504040128 | 26743 | 456520 | 0.0938 | 0.1838 | 0.5387 | 0.8487 | 0.9712 | 0.9965 | 1.13958295010145 |
| sens | HFpEFmeta | GCST90274804 | IL18R1 | 14 | 181.774031458346 | 19.7258501783591 | scenario_1% | 0.01 | 26743 | 456520 | 0.068 | 0.1178 | 0.324 | 0.5892 | 0.805 | 0.9259 | 1.19853882461236 |
| sens | HFpEFmeta | GCST90274804 | IL18R1 | 14 | 181.774031458346 | 19.7258501783591 | scenario_2% | 0.02 | 26743 | 456520 | 0.0975 | 0.1934 | 0.566 | 0.871 | 0.9787 | 0.9979 | 1.13461769202034 |
| sens | HFpEFmeta | GCST90274804 | IL18R1 | 14 | 181.774031458346 | 19.7258501783591 | scenario_5% | 0.05 | 26743 | 456520 | 0.1814 | 0.4093 | 0.9196 | 0.9983 | 1 | 1 | 1.08245219126851 |
| sens | HFpEFmeta | GCST90274805 | IL1A | 13 | 32.1739368709855 | 19.6122448979592 | empirical_F_mean | 0.0283294670674582 | 26743 | 456520 | 0.121 | 0.2555 | 0.7159 | 0.9572 | 0.9973 | 0.9999 | 1.1114806164854 |
| sens | HFpEFmeta | GCST90274805 | IL1A | 13 | 32.1739368709855 | 19.6122448979592 | empirical_F_min | 0.0172834792184597 | 26743 | 456520 | 0.0897 | 0.173 | 0.5066 | 0.8195 | 0.9597 | 0.9941 | 1.14585601960314 |
| sens | HFpEFmeta | GCST90274805 | IL1A | 13 | 32.1739368709855 | 19.6122448979592 | scenario_1% | 0.01 | 26743 | 456520 | 0.068 | 0.1178 | 0.324 | 0.5892 | 0.805 | 0.9259 | 1.19853882461236 |
| sens | HFpEFmeta | GCST90274805 | IL1A | 13 | 32.1739368709855 | 19.6122448979592 | scenario_2% | 0.02 | 26743 | 456520 | 0.0975 | 0.1934 | 0.566 | 0.871 | 0.9787 | 0.9979 | 1.13461769202034 |
| sens | HFpEFmeta | GCST90274805 | IL1A | 13 | 32.1739368709855 | 19.6122448979592 | scenario_5% | 0.05 | 26743 | 456520 | 0.1814 | 0.4093 | 0.9196 | 0.9983 | 1 | 1 | 1.08245219126851 |
| sens | HFpEFmeta | GCST90274806 | IL2 | 9 | 22.047323088007 | 19.7470828983472 | empirical_F_mean | 0.01344891360634 | 26743 | 456520 | 0.0785 | 0.144 | 0.4143 | 0.7172 | 0.9049 | 0.9767 | 1.16771672120571 |
| sens | HFpEFmeta | GCST90274806 | IL2 | 9 | 22.047323088007 | 19.7470828983472 | empirical_F_min | 0.0120476405327718 | 26743 | 456520 | 0.0743 | 0.1334 | 0.3783 | 0.6697 | 0.8718 | 0.9623 | 1.1784659136817 |
| sens | HFpEFmeta | GCST90274806 | IL2 | 9 | 22.047323088007 | 19.7470828983472 | scenario_1% | 0.01 | 26743 | 456520 | 0.068 | 0.1178 | 0.324 | 0.5892 | 0.805 | 0.9259 | 1.19853882461236 |
| sens | HFpEFmeta | GCST90274806 | IL2 | 9 | 22.047323088007 | 19.7470828983472 | scenario_2% | 0.02 | 26743 | 456520 | 0.0975 | 0.1934 | 0.566 | 0.871 | 0.9787 | 0.9979 | 1.13461769202034 |
| sens | HFpEFmeta | GCST90274806 | IL2 | 9 | 22.047323088007 | 19.7470828983472 | scenario_5% | 0.05 | 26743 | 456520 | 0.1814 | 0.4093 | 0.9196 | 0.9983 | 1 | 1 | 1.08245219126851 |
| sens | HFpEFmeta | GCST90274807 | IL20 | 5 | 20.6503073892775 | 20.105098855359 | empirical_F_mean | 0.0069988466339957 | 26743 | 456520 | 0.0585 | 0.0947 | 0.2412 | 0.4476 | 0.6549 | 0.813 | 1.24500005290731 |
| sens | HFpEFmeta | GCST90274807 | IL20 | 5 | 20.6503073892775 | 20.105098855359 | empirical_F_min | 0.0068143152182799 | 26743 | 456520 | 0.0579 | 0.0932 | 0.2361 | 0.438 | 0.6433 | 0.8026 | 1.24898452813496 |
| sens | HFpEFmeta | GCST90274807 | IL20 | 5 | 20.6503073892775 | 20.105098855359 | scenario_1% | 0.01 | 26743 | 456520 | 0.068 | 0.1178 | 0.324 | 0.5892 | 0.805 | 0.9259 | 1.19853882461236 |
| sens | HFpEFmeta | GCST90274807 | IL20 | 5 | 20.6503073892775 | 20.105098855359 | scenario_2% | 0.02 | 26743 | 456520 | 0.0975 | 0.1934 | 0.566 | 0.871 | 0.9787 | 0.9979 | 1.13461769202034 |
| sens | HFpEFmeta | GCST90274807 | IL20 | 5 | 20.6503073892775 | 20.105098855359 | scenario_5% | 0.05 | 26743 | 456520 | 0.1814 | 0.4093 | 0.9196 | 0.9983 | 1 | 1 | 1.08245219126851 |
| sens | HFpEFmeta | GCST90274808 | IL20RA | 6 | 23.0062336551511 | 19.7858852292488 | empirical_F_mean | 0.0093552926881218 | 26743 | 456520 | 0.066 | 0.1129 | 0.3065 | 0.5611 | 0.7785 | 0.9089 | 1.20635441954691 |
| sens | HFpEFmeta | GCST90274808 | IL20RA | 6 | 23.0062336551511 | 19.7858852292488 | empirical_F_min | 0.0080475213170197 | 26743 | 456520 | 0.0619 | 0.1028 | 0.2705 | 0.5002 | 0.7154 | 0.8632 | 1.22540547986125 |
| sens | HFpEFmeta | GCST90274808 | IL20RA | 6 | 23.0062336551511 | 19.7858852292488 | scenario_1% | 0.01 | 26743 | 456520 | 0.068 | 0.1178 | 0.324 | 0.5892 | 0.805 | 0.9259 | 1.19853882461236 |
| sens | HFpEFmeta | GCST90274808 | IL20RA | 6 | 23.0062336551511 | 19.7858852292488 | scenario_2% | 0.02 | 26743 | 456520 | 0.0975 | 0.1934 | 0.566 | 0.871 | 0.9787 | 0.9979 | 1.13461769202034 |
| sens | HFpEFmeta | GCST90274808 | IL20RA | 6 | 23.0062336551511 | 19.7858852292488 | scenario_5% | 0.05 | 26743 | 456520 | 0.1814 | 0.4093 | 0.9196 | 0.9983 | 1 | 1 | 1.08245219126851 |
| sens | HFpEFmeta | GCST90274809 | IL22RA1 | 9 | 21.3950289761688 | 19.9019935903478 | empirical_F_mean | 0.013051589848122 | 26743 | 456520 | 0.0773 | 0.141 | 0.4042 | 0.7043 | 0.8964 | 0.9733 | 1.17057076867131 |
| sens | HFpEFmeta | GCST90274809 | IL22RA1 | 9 | 21.3950289761688 | 19.9019935903478 | empirical_F_min | 0.0121420236109863 | 26743 | 456520 | 0.0746 | 0.1341 | 0.3808 | 0.673 | 0.8743 | 0.9635 | 1.17767793686854 |
| sens | HFpEFmeta | GCST90274809 | IL22RA1 | 9 | 21.3950289761688 | 19.9019935903478 | scenario_1% | 0.01 | 26743 | 456520 | 0.068 | 0.1178 | 0.324 | 0.5892 | 0.805 | 0.9259 | 1.19853882461236 |
| sens | HFpEFmeta | GCST90274809 | IL22RA1 | 9 | 21.3950289761688 | 19.9019935903478 | scenario_2% | 0.02 | 26743 | 456520 | 0.0975 | 0.1934 | 0.566 | 0.871 | 0.9787 | 0.9979 | 1.13461769202034 |
| sens | HFpEFmeta | GCST90274809 | IL22RA1 | 9 | 21.3950289761688 | 19.9019935903478 | scenario_5% | 0.05 | 26743 | 456520 | 0.1814 | 0.4093 | 0.9196 | 0.9983 | 1 | 1 | 1.08245219126851 |
| sens | HFpEFmeta | GCST90274810 | IL24 | 7 | 21.7805551000204 | 19.8286851211073 | empirical_F_mean | 0.0103338859576192 | 26743 | 456520 | 0.0691 | 0.1204 | 0.333 | 0.6032 | 0.8176 | 0.9335 | 1.19481546732137 |
| sens | HFpEFmeta | GCST90274810 | IL24 | 7 | 21.7805551000204 | 19.8286851211073 | empirical_F_min | 0.0094090569251083 | 26743 | 456520 | 0.0662 | 0.1133 | 0.3079 | 0.5635 | 0.7808 | 0.9104 | 1.20566818613065 |
| sens | HFpEFmeta | GCST90274810 | IL24 | 7 | 21.7805551000204 | 19.8286851211073 | scenario_1% | 0.01 | 26743 | 456520 | 0.068 | 0.1178 | 0.324 | 0.5892 | 0.805 | 0.9259 | 1.19853882461236 |
| sens | HFpEFmeta | GCST90274810 | IL24 | 7 | 21.7805551000204 | 19.8286851211073 | scenario_2% | 0.02 | 26743 | 456520 | 0.0975 | 0.1934 | 0.566 | 0.871 | 0.9787 | 0.9979 | 1.13461769202034 |
| sens | HFpEFmeta | GCST90274810 | IL24 | 7 | 21.7805551000204 | 19.8286851211073 | scenario_5% | 0.05 | 26743 | 456520 | 0.1814 | 0.4093 | 0.9196 | 0.9983 | 1 | 1 | 1.08245219126851 |
| sens | HFpEFmeta | GCST90274811 | IL2RB | 5 | 21.7568268556597 | 19.8185876034257 | empirical_F_mean | 0.0073733175593814 | 26743 | 456520 | 0.0598 | 0.0976 | 0.2517 | 0.4668 | 0.6775 | 0.8325 | 1.23745075462121 |
| sens | HFpEFmeta | GCST90274811 | IL2RB | 5 | 21.7568268556597 | 19.8185876034257 | empirical_F_min | 0.0067173370814362 | 26743 | 456520 | 0.0576 | 0.0925 | 0.2333 | 0.433 | 0.6371 | 0.797 | 1.25115498642139 |
| sens | HFpEFmeta | GCST90274811 | IL2RB | 5 | 21.7568268556597 | 19.8185876034257 | scenario_1% | 0.01 | 26743 | 456520 | 0.068 | 0.1178 | 0.324 | 0.5892 | 0.805 | 0.9259 | 1.19853882461236 |
| sens | HFpEFmeta | GCST90274811 | IL2RB | 5 | 21.7568268556597 | 19.8185876034257 | scenario_2% | 0.02 | 26743 | 456520 | 0.0975 | 0.1934 | 0.566 | 0.871 | 0.9787 | 0.9979 | 1.13461769202034 |
| sens | HFpEFmeta | GCST90274811 | IL2RB | 5 | 21.7568268556597 | 19.8185876034257 | scenario_5% | 0.05 | 26743 | 456520 | 0.1814 | 0.4093 | 0.9196 | 0.9983 | 1 | 1 | 1.08245219126851 |
| sens | HFpEFmeta | GCST90274812 | IL33 | 10 | 20.9104785183906 | 19.5175861348492 | empirical_F_mean | 0.0141737988235191 | 26743 | 456520 | 0.0806 | 0.1495 | 0.4325 | 0.7396 | 0.9188 | 0.9819 | 1.16285073006573 |
| sens | HFpEFmeta | GCST90274812 | IL33 | 10 | 20.9104785183906 | 19.5175861348492 | empirical_F_min | 0.0132309004960914 | 26743 | 456520 | 0.0778 | 0.1424 | 0.4088 | 0.7102 | 0.9003 | 0.9749 | 1.16926531685373 |

| analysis | outcome | gcst | gene | n_iv | mean_F | min_F | R2_source | R2_used | case_n | ctrl_n | power_OR1.03 | power_OR1.05 | power_OR1.10 | power_OR1.15 | power_OR1.20 | power_OR1.25 | OR_at_80pct |
|---|---|---|---|---|---|---|---|---|---|---|---|---|---|---|---|---|---|
| sens | HFpEFmeta | GCST90274812 | IL33 | 10 | 20.9104785183906 | 19.5175861348492 | scenario_1% | 0.01 | 26743 | 456520 | 0.068 | 0.1178 | 0.324 | 0.5892 | 0.805 | 0.9259 | 1.19853882461236 |
| sens | HFpEFmeta | GCST90274812 | IL33 | 10 | 20.9104785183906 | 19.5175861348492 | scenario_2% | 0.02 | 26743 | 456520 | 0.0975 | 0.1934 | 0.566 | 0.871 | 0.9787 | 0.9979 | 1.13461769202034 |
| sens | HFpEFmeta | GCST90274812 | IL33 | 10 | 20.9104785183906 | 19.5175861348492 | scenario_5% | 0.05 | 26743 | 456520 | 0.1814 | 0.4093 | 0.9196 | 0.9983 | 1 | 1 | 1.08245219126851 |
| sens | HFpEFmeta | GCST90274813 | IL4 | 9 | 21.5391862366495 | 19.5722240025637 | empirical_F_mean | 0.013139401582414 | 26743 | 456520 | 0.0775 | 0.1417 | 0.4065 | 0.7072 | 0.8983 | 0.9741 | 1.16992780667705 |
| sens | HFpEFmeta | GCST90274813 | IL4 | 9 | 21.5391862366495 | 19.5722240025637 | empirical_F_min | 0.0119411011482868 | 26743 | 456520 | 0.074 | 0.1326 | 0.3756 | 0.6658 | 0.8689 | 0.961 | 1.17936774890034 |
| sens | HFpEFmeta | GCST90274813 | IL4 | 9 | 21.5391862366495 | 19.5722240025637 | scenario_1% | 0.01 | 26743 | 456520 | 0.068 | 0.1178 | 0.324 | 0.5892 | 0.805 | 0.9259 | 1.19853882461236 |
| sens | HFpEFmeta | GCST90274813 | IL4 | 9 | 21.5391862366495 | 19.5722240025637 | scenario_2% | 0.02 | 26743 | 456520 | 0.0975 | 0.1934 | 0.566 | 0.871 | 0.9787 | 0.9979 | 1.13461769202034 |
| sens | HFpEFmeta | GCST90274813 | IL4 | 9 | 21.5391862366495 | 19.5722240025637 | scenario_5% | 0.05 | 26743 | 456520 | 0.1814 | 0.4093 | 0.9196 | 0.9983 | 1 | 1 | 1.08245219126851 |
| sens | HFpEFmeta | GCST90274814 | IL5 | 8 | 21.2972722717898 | 19.5758501112779 | empirical_F_mean | 0.011548481334714 | 26743 | 456520 | 0.0728 | 0.1296 | 0.3653 | 0.6513 | 0.8577 | 0.9555 | 1.18280972466561 |
| sens | HFpEFmeta | GCST90274814 | IL5 | 8 | 21.2972722717898 | 19.5758501112779 | empirical_F_min | 0.0106162760156259 | 26743 | 456520 | 0.0699 | 0.1225 | 0.3405 | 0.6148 | 0.8277 | 0.9393 | 1.19182024479699 |
| sens | HFpEFmeta | GCST90274814 | IL5 | 8 | 21.2972722717898 | 19.5758501112779 | scenario_1% | 0.01 | 26743 | 456520 | 0.068 | 0.1178 | 0.324 | 0.5892 | 0.805 | 0.9259 | 1.19853882461236 |
| sens | HFpEFmeta | GCST90274814 | IL5 | 8 | 21.2972722717898 | 19.5758501112779 | scenario_2% | 0.02 | 26743 | 456520 | 0.0975 | 0.1934 | 0.566 | 0.871 | 0.9787 | 0.9979 | 1.13461769202034 |
| sens | HFpEFmeta | GCST90274814 | IL5 | 8 | 21.2972722717898 | 19.5758501112779 | scenario_5% | 0.05 | 26743 | 456520 | 0.1814 | 0.4093 | 0.9196 | 0.9983 | 1 | 1 | 1.08245219126851 |
| sens | HFpEFmeta | GCST90274815 | IL6 | 7 | 47.73514368855 | 20.5424149888722 | empirical_F_mean | 0.0226083892959707 | 26743 | 456520 | 0.1049 | 0.2129 | 0.6182 | 0.9077 | 0.9887 | 0.9992 | 1.12591959496913 |
| sens | HFpEFmeta | GCST90274815 | IL6 | 7 | 47.73514368855 | 20.5424149888722 | empirical_F_min | 0.0097472625990219 | 26743 | 456520 | 0.0673 | 0.1159 | 0.3171 | 0.5784 | 0.7949 | 0.9196 | 1.20149845682914 |
| sens | HFpEFmeta | GCST90274815 | IL6 | 7 | 47.73514368855 | 20.5424149888722 | scenario_1% | 0.01 | 26743 | 456520 | 0.068 | 0.1178 | 0.324 | 0.5892 | 0.805 | 0.9259 | 1.19853882461236 |
| sens | HFpEFmeta | GCST90274815 | IL6 | 7 | 47.73514368855 | 20.5424149888722 | scenario_2% | 0.02 | 26743 | 456520 | 0.0975 | 0.1934 | 0.566 | 0.871 | 0.9787 | 0.9979 | 1.13461769202034 |
| sens | HFpEFmeta | GCST90274815 | IL6 | 7 | 47.73514368855 | 20.5424149888722 | scenario_5% | 0.05 | 26743 | 456520 | 0.1814 | 0.4093 | 0.9196 | 0.9983 | 1 | 1 | 1.08245219126851 |
| sens | HFpEFmeta | GCST90274816 | IL7 | 12 | 21.7606996104146 | 19.6410123966942 | empirical_F_mean | 0.0176991074100768 | 26743 | 456520 | 0.0909 | 0.1761 | 0.516 | 0.8284 | 0.9634 | 0.9949 | 1.1439574571534 |
| sens | HFpEFmeta | GCST90274816 | IL7 | 12 | 21.7606996104146 | 19.6410123966942 | empirical_F_min | 0.0159773511680676 | 26743 | 456520 | 0.0859 | 0.1631 | 0.4762 | 0.789 | 0.9457 | 0.9905 | 1.15233729809919 |
| sens | HFpEFmeta | GCST90274816 | IL7 | 12 | 21.7606996104146 | 19.6410123966942 | scenario_1% | 0.01 | 26743 | 456520 | 0.068 | 0.1178 | 0.324 | 0.5892 | 0.805 | 0.9259 | 1.19853882461236 |
| sens | HFpEFmeta | GCST90274816 | IL7 | 12 | 21.7606996104146 | 19.6410123966942 | scenario_2% | 0.02 | 26743 | 456520 | 0.0975 | 0.1934 | 0.566 | 0.871 | 0.9787 | 0.9979 | 1.13461769202034 |
| sens | HFpEFmeta | GCST90274816 | IL7 | 12 | 21.7606996104146 | 19.6410123966942 | scenario_5% | 0.05 | 26743 | 456520 | 0.1814 | 0.4093 | 0.9196 | 0.9983 | 1 | 1 | 1.08245219126851 |
| main | HFpEFmeta | GCST90274833 | KITLG | 8 | 101.172954729819 | 33.5829750067186 | empirical_F_mean | 0.0545657790351906 | 26743 | 456520 | 0.194 | 0.4396 | 0.9398 | 0.9992 | 1 | 1 | 1.07875524172308 |
| sens | HFpEFmeta | GCST90274833 | KITLG | 31 | 42.0391627187883 | 19.8321777777778 | empirical_F_mean | 0.0882097326214623 | 26743 | 456520 | 0.2859 | 0.6327 | 0.9939 | 1 | 1 | 1 | 1.06131797672503 |
| main | HFpEFmeta | GCST90274833 | KITLG | 8 | 101.172954729819 | 33.5829750067186 | empirical_F_min | 0.0181952721073396 | 26743 | 456520 | 0.0923 | 0.1798 | 0.5271 | 0.8385 | 0.9674 | 0.9958 | 1.14178327283383 |
| sens | HFpEFmeta | GCST90274833 | KITLG | 31 | 42.0391627187883 | 19.8321777777778 | empirical_F_min | 0.0416760103898989 | 26743 | 456520 | 0.1583 | 0.352 | 0.8665 | 0.9939 | 0.9999 | 1 | 1.09076017887059 |
| main | HFpEFmeta | GCST90274833 | KITLG | 8 | 101.172954729819 | 33.5829750067186 | scenario_1% | 0.01 | 26743 | 456520 | 0.068 | 0.1178 | 0.324 | 0.5892 | 0.805 | 0.9259 | 1.19853882461236 |
| sens | HFpEFmeta | GCST90274833 | KITLG | 31 | 42.0391627187883 | 19.8321777777778 | scenario_1% | 0.01 | 26743 | 456520 | 0.068 | 0.1178 | 0.324 | 0.5892 | 0.805 | 0.9259 | 1.19853882461236 |
| main | HFpEFmeta | GCST90274833 | KITLG | 8 | 101.172954729819 | 33.5829750067186 | scenario_2% | 0.02 | 26743 | 456520 | 0.0975 | 0.1934 | 0.566 | 0.871 | 0.9787 | 0.9979 | 1.13461769202034 |
| sens | HFpEFmeta | GCST90274833 | KITLG | 31 | 42.0391627187883 | 19.8321777777778 | scenario_2% | 0.02 | 26743 | 456520 | 0.0975 | 0.1934 | 0.566 | 0.871 | 0.9787 | 0.9979 | 1.13461769202034 |
| main | HFpEFmeta | GCST90274833 | KITLG | 8 | 101.172954729819 | 33.5829750067186 | scenario_5% | 0.05 | 26743 | 456520 | 0.1814 | 0.4093 | 0.9196 | 0.9983 | 1 | 1 | 1.08245219126851 |
| sens | HFpEFmeta | GCST90274833 | KITLG | 31 | 42.0391627187883 | 19.8321777777778 | scenario_5% | 0.05 | 26743 | 456520 | 0.1814 | 0.4093 | 0.9196 | 0.9983 | 1 | 1 | 1.08245219126851 |
| sens | HFpEFmeta | GCST90274819 | LIF | 11 | 21.1144994356634 | 19.5636094674556 | empirical_F_mean | 0.0157430821675777 | 26743 | 456520 | 0.0852 | 0.1614 | 0.4707 | 0.783 | 0.9427 | 0.9897 | 1.1535912680784 |
| sens | HFpEFmeta | GCST90274819 | LIF | 11 | 21.1144994356634 | 19.5636094674556 | empirical_F_min | 0.0145882639860562 | 26743 | 456520 | 0.0818 | 0.1526 | 0.4427 | 0.7517 | 0.9259 | 0.9844 | 1.16024762296324 |
| sens | HFpEFmeta | GCST90274819 | LIF | 11 | 21.1144994356634 | 19.5636094674556 | scenario_1% | 0.01 | 26743 | 456520 | 0.068 | 0.1178 | 0.324 | 0.5892 | 0.805 | 0.9259 | 1.19853882461236 |
| sens | HFpEFmeta | GCST90274819 | LIF | 11 | 21.1144994356634 | 19.5636094674556 | scenario_2% | 0.02 | 26743 | 456520 | 0.0975 | 0.1934 | 0.566 | 0.871 | 0.9787 | 0.9979 | 1.13461769202034 |
| sens | HFpEFmeta | GCST90274819 | LIF | 11 | 21.1144994356634 | 19.5636094674556 | scenario_5% | 0.05 | 26743 | 456520 | 0.1814 | 0.4093 | 0.9196 | 0.9983 | 1 | 1 | 1.08245219126851 |
| sens | HFpEFmeta | GCST90274820 | LIFR | 13 | 46.8564985259006 | 19.571776 | empirical_F_mean | 0.0412166178687414 | 26743 | 456520 | 0.157 | 0.3488 | 0.8628 | 0.9934 | 0.9999 | 1 | 1.09129381427893 |
| sens | HFpEFmeta | GCST90274820 | LIFR | 13 | 46.8564985259006 | 19.571776 | empirical_F_min | 0.0172478629303725 | 26743 | 456520 | 0.0896 | 0.1727 | 0.5058 | 0.8187 | 0.9594 | 0.994 | 1.14602215011831 |
| sens | HFpEFmeta | GCST90274820 | LIFR | 13 | 46.8564985259006 | 19.571776 | scenario_1% | 0.01 | 26743 | 456520 | 0.068 | 0.1178 | 0.324 | 0.5892 | 0.805 | 0.9259 | 1.19853882461236 |
| sens | HFpEFmeta | GCST90274820 | LIFR | 13 | 46.8564985259006 | 19.571776 | scenario_2% | 0.02 | 26743 | 456520 | 0.0975 | 0.1934 | 0.566 | 0.871 | 0.9787 | 0.9979 | 1.13461769202034 |
| sens | HFpEFmeta | GCST90274820 | LIFR | 13 | 46.8564985259006 | 19.571776 | scenario_5% | 0.05 | 26743 | 456520 | 0.1814 | 0.4093 | 0.9196 | 0.9983 | 1 | 1 | 1.08245219126851 |
| sens | HFpEFmeta | GCST90274840 | LTA | 10 | 314.928968030996 | 19.69140625 | empirical_F_mean | 0.209297836588516 | 26743 | 456520 | 0.5746 | 0.9432 | 1 | 1 | 1 | 1 | 1.03932034669359 |
| sens | HFpEFmeta | GCST90274840 | LTA | 10 | 314.928968030996 | 19.69140625 | empirical_F_min | 0.0133485752295883 | 26743 | 456520 | 0.0782 | 0.1433 | 0.4118 | 0.714 | 0.9028 | 0.9759 | 1.16842428694478 |
| sens | HFpEFmeta | GCST90274840 | LTA | 10 | 314.928968030996 | 19.69140625 | scenario_1% | 0.01 | 26743 | 456520 | 0.068 | 0.1178 | 0.324 | 0.5892 | 0.805 | 0.9259 | 1.19853882461236 |
| sens | HFpEFmeta | GCST90274840 | LTA | 10 | 314.928968030996 | 19.69140625 | scenario_2% | 0.02 | 26743 | 456520 | 0.0975 | 0.1934 | 0.566 | 0.871 | 0.9787 | 0.9979 | 1.13461769202034 |
| sens | HFpEFmeta | GCST90274840 | LTA | 10 | 314.928968030996 | 19.69140625 | scenario_5% | 0.05 | 26743 | 456520 | 0.1814 | 0.4093 | 0.9196 | 0.9983 | 1 | 1 | 1.08245219126851 |
| main | HFpEFmeta | GCST90274826 | MMP1 | 4 | 42.4474991945637 | 31.2179390274628 | empirical_F_mean | 0.0114921384902895 | 26743 | 456520 | 0.0726 | 0.1292 | 0.3638 | 0.6491 | 0.856 | 0.9546 | 1.18331963589816 |
| sens | HFpEFmeta | GCST90274826 | MMP1 | 13 | 28.0129359778016 | 19.8795296511957 | empirical_F_mean | 0.0246726184652423 | 26743 | 456520 | 0.1108 | 0.2284 | 0.656 | 0.9297 | 0.9933 | 0.9997 | 1.12009787648862 |
| main | HFpEFmeta | GCST90274826 | MMP1 | 4 | 42.4474991945637 | 31.2179390274628 | empirical_F_min | 0.0084583020196257 | 26743 | 456520 | 0.0632 | 0.106 | 0.2818 | 0.5199 | 0.7366 | 0.8794 | 1.21888232180158 |
| sens | HFpEFmeta | GCST90274826 | MMP1 | 13 | 28.0129359778016 | 19.8795296511957 | empirical_F_min | 0.017518709053046 | 26743 | 456520 | 0.0904 | 0.1747 | 0.5119 | 0.8246 | 0.9618 | 0.9946 | 1.14477255262719 |
| main | HFpEFmeta | GCST90274826 | MMP1 | 4 | 42.4474991945637 | 31.2179390274628 | scenario_1% | 0.01 | 26743 | 456520 | 0.068 | 0.1178 | 0.324 | 0.5892 | 0.805 | 0.9259 | 1.19853882461236 |
| sens | HFpEFmeta | GCST90274826 | MMP1 | 13 | 28.0129359778016 | 19.8795296511957 | scenario_1% | 0.01 | 26743 | 456520 | 0.068 | 0.1178 | 0.324 | 0.5892 | 0.805 | 0.9259 | 1.19853882461236 |
| main | HFpEFmeta | GCST90274826 | MMP1 | 4 | 42.4474991945637 | 31.2179390274628 | scenario_2% | 0.02 | 26743 | 456520 | 0.0975 | 0.1934 | 0.566 | 0.871 | 0.9787 | 0.9979 | 1.13461769202034 |
| sens | HFpEFmeta | GCST90274826 | MMP1 | 13 | 28.0129359778016 | 19.8795296511957 | scenario_2% | 0.02 | 26743 | 456520 | 0.0975 | 0.1934 | 0.566 | 0.871 | 0.9787 | 0.9979 | 1.13461769202034 |
| main | HFpEFmeta | GCST90274826 | MMP1 | 4 | 42.4474991945637 | 31.2179390274628 | scenario_5% | 0.05 | 26743 | 456520 | 0.1814 | 0.4093 | 0.9196 | 0.9983 | 1 | 1 | 1.08245219126851 |
| sens | HFpEFmeta | GCST90274826 | MMP1 | 13 | 28.0129359778016 | 19.8795296511957 | scenario_5% | 0.05 | 26743 | 456520 | 0.1814 | 0.4093 | 0.9196 | 0.9983 | 1 | 1 | 1.08245219126851 |
| sens | HFpEFmeta | GCST90274827 | MMP10 | 7 | 21.3462086930015 | 19.6410123966942 | empirical_F_mean | 0.0101281064469948 | 26743 | 456520 | 0.0684 | 0.1188 | 0.3274 | 0.5946 | 0.8099 | 0.9289 | 1.19708589417266 |
| sens | HFpEFmeta | GCST90274827 | MMP10 | 7 | 21.3462086930015 | 19.6410123966942 | empirical_F_min | 0.0093201215147061 | 26743 | 456520 | 0.0659 | 0.1126 | 0.3055 | 0.5596 | 0.7769 | 0.9079 | 1.20680695235381 |
| sens | HFpEFmeta | GCST90274827 | MMP10 | 7 | 21.3462086930015 | 19.6410123966942 | scenario_1% | 0.01 | 26743 | 456520 | 0.068 | 0.1178 | 0.324 | 0.5892 | 0.805 | 0.9259 | 1.19853882461236 |
| sens | HFpEFmeta | GCST90274827 | MMP10 | 7 | 21.3462086930015 | 19.6410123966942 | scenario_2% | 0.02 | 26743 | 456520 | 0.0975 | 0.1934 | 0.566 | 0.871 | 0.9787 | 0.9979 | 1.13461769202034 |

| analysis | outcome | gcst | gene | n_iv | mean_F | min_F | R2_source | R2_used | case_n | ctrl_n | power_OR1.03 | power_OR1.05 | power_OR1.10 | power_OR1.15 | power_OR1.20 | power_OR1.25 | OR_at_80pct |
|---|---|---|---|---|---|---|---|---|---|---|---|---|---|---|---|---|---|
| sens | HFpEFmeta | GCST90274827 | MMP10 | 7 | 21.3462086930015 | 19.6410123966942 | scenario_5% | 0.05 | 26743 | 456520 | 0.1814 | 0.4093 | 0.9196 | 0.9983 | 1 | 1 | 1.08245219126851 |
| sens | HFpEFmeta | GCST90274762 | NGF | 13 | 22.4331659717643 | 20.3156507917619 | empirical_F_mean | 0.0197656632655687 | 26743 | 456520 | 0.0968 | 0.1916 | 0.5611 | 0.8672 | 0.9775 | 0.9977 | 1.13548829863566 |
| sens | HFpEFmeta | GCST90274762 | NGF | 13 | 22.4331659717643 | 20.3156507917619 | empirical_F_min | 0.0179025087684272 | 26743 | 456520 | 0.0915 | 0.1776 | 0.5206 | 0.8326 | 0.9651 | 0.9953 | 1.14305439137681 |
| sens | HFpEFmeta | GCST90274762 | NGF | 13 | 22.4331659717643 | 20.3156507917619 | scenario_1% | 0.01 | 26743 | 456520 | 0.068 | 0.1178 | 0.324 | 0.5892 | 0.805 | 0.9259 | 1.19853882461236 |
| sens | HFpEFmeta | GCST90274762 | NGF | 13 | 22.4331659717643 | 20.3156507917619 | scenario_2% | 0.02 | 26743 | 456520 | 0.0975 | 0.1934 | 0.566 | 0.871 | 0.9787 | 0.9979 | 1.13461769202034 |
| sens | HFpEFmeta | GCST90274762 | NGF | 13 | 22.4331659717643 | 20.3156507917619 | scenario_5% | 0.05 | 26743 | 456520 | 0.1814 | 0.4093 | 0.9196 | 0.9983 | 1 | 1 | 1.08245219126851 |
| sens | HFpEFmeta | GCST90274828 | NRTN | 4 | 21.9616246945877 | 19.7825796391178 | empirical_F_mean | 0.0059540956532865 | 26743 | 456520 | 0.0551 | 0.0865 | 0.2119 | 0.3922 | 0.5853 | 0.7478 | 1.2703845097121 |
| sens | HFpEFmeta | GCST90274828 | NRTN | 4 | 21.9616246945877 | 19.7825796391178 | empirical_F_min | 0.0053641190906439 | 26743 | 456520 | 0.053 | 0.0818 | 0.1952 | 0.3596 | 0.5417 | 0.7033 | 1.28854029448835 |
| sens | HFpEFmeta | GCST90274828 | NRTN | 4 | 21.9616246945877 | 19.7825796391178 | scenario_1% | 0.01 | 26743 | 456520 | 0.068 | 0.1178 | 0.324 | 0.5892 | 0.805 | 0.9259 | 1.19853882461236 |
| sens | HFpEFmeta | GCST90274828 | NRTN | 4 | 21.9616246945877 | 19.7825796391178 | scenario_2% | 0.02 | 26743 | 456520 | 0.0975 | 0.1934 | 0.566 | 0.871 | 0.9787 | 0.9979 | 1.13461769202034 |
| sens | HFpEFmeta | GCST90274828 | NRTN | 4 | 21.9616246945877 | 19.7825796391178 | scenario_5% | 0.05 | 26743 | 456520 | 0.1814 | 0.4093 | 0.9196 | 0.9983 | 1 | 1 | 1.08245219126851 |
| sens | HFpEFmeta | GCST90274829 | NTF3 | 12 | 24.0319306032925 | 19.5347321110716 | empirical_F_mean | 0.019543409000181 | 26743 | 456520 | 0.0962 | 0.19 | 0.5564 | 0.8634 | 0.9763 | 0.9975 | 1.13632948275433 |
| sens | HFpEFmeta | GCST90274829 | NTF3 | 12 | 24.0319306032925 | 19.5347321110716 | empirical_F_min | 0.0158910099586168 | 26743 | 456520 | 0.0856 | 0.1625 | 0.4742 | 0.7868 | 0.9446 | 0.9902 | 1.15279594195624 |
| sens | HFpEFmeta | GCST90274829 | NTF3 | 12 | 24.0319306032925 | 19.5347321110716 | scenario_1% | 0.01 | 26743 | 456520 | 0.068 | 0.1178 | 0.324 | 0.5892 | 0.805 | 0.9259 | 1.19853882461236 |
| sens | HFpEFmeta | GCST90274829 | NTF3 | 12 | 24.0319306032925 | 19.5347321110716 | scenario_2% | 0.02 | 26743 | 456520 | 0.0975 | 0.1934 | 0.566 | 0.871 | 0.9787 | 0.9979 | 1.13461769202034 |
| sens | HFpEFmeta | GCST90274829 | NTF3 | 12 | 24.0319306032925 | 19.5347321110716 | scenario_5% | 0.05 | 26743 | 456520 | 0.1814 | 0.4093 | 0.9196 | 0.9983 | 1 | 1 | 1.08245219126851 |
| main | HFpEFmeta | GCST90274831 | OSM | 3 | 58.3030393237461 | 30.1061922644664 | empirical_F_mean | 0.0118259319978907 | 26743 | 456520 | 0.0736 | 0.1317 | 0.3726 | 0.6616 | 0.8657 | 0.9594 | 1.18035774595568 |
| sens | HFpEFmeta | GCST90274831 | OSM | 13 | 30.4127506961317 | 20.1197752572989 | empirical_F_mean | 0.0267819201187874 | 26743 | 456520 | 0.1167 | 0.244 | 0.6917 | 0.9471 | 0.996 | 0.9999 | 1.11489901512169 |
| main | HFpEFmeta | GCST90274831 | OSM | 3 | 58.3030393237461 | 30.1061922644664 | empirical_F_min | 0.0061182717165879 | 26743 | 456520 | 0.0556 | 0.0878 | 0.2165 | 0.4011 | 0.5968 | 0.7591 | 1.26589124762983 |
| sens | HFpEFmeta | GCST90274831 | OSM | 13 | 30.4127506961317 | 20.1197752572989 | empirical_F_min | 0.0177301352164709 | 26743 | 456520 | 0.091 | 0.1763 | 0.5167 | 0.8291 | 0.9637 | 0.995 | 1.14381861707559 |
| main | HFpEFmeta | GCST90274831 | OSM | 3 | 58.3030393237461 | 30.1061922644664 | scenario_1% | 0.01 | 26743 | 456520 | 0.068 | 0.1178 | 0.324 | 0.5892 | 0.805 | 0.9259 | 1.19853882461236 |
| sens | HFpEFmeta | GCST90274831 | OSM | 13 | 30.4127506961317 | 20.1197752572989 | scenario_1% | 0.01 | 26743 | 456520 | 0.068 | 0.1178 | 0.324 | 0.5892 | 0.805 | 0.9259 | 1.19853882461236 |
| main | HFpEFmeta | GCST90274831 | OSM | 3 | 58.3030393237461 | 30.1061922644664 | scenario_2% | 0.02 | 26743 | 456520 | 0.0975 | 0.1934 | 0.566 | 0.871 | 0.9787 | 0.9979 | 1.13461769202034 |
| sens | HFpEFmeta | GCST90274831 | OSM | 13 | 30.4127506961317 | 20.1197752572989 | scenario_2% | 0.02 | 26743 | 456520 | 0.0975 | 0.1934 | 0.566 | 0.871 | 0.9787 | 0.9979 | 1.13461769202034 |
| main | HFpEFmeta | GCST90274831 | OSM | 3 | 58.3030393237461 | 30.1061922644664 | scenario_5% | 0.05 | 26743 | 456520 | 0.1814 | 0.4093 | 0.9196 | 0.9983 | 1 | 1 | 1.08245219126851 |
| sens | HFpEFmeta | GCST90274831 | OSM | 13 | 30.4127506961317 | 20.1197752572989 | scenario_5% | 0.05 | 26743 | 456520 | 0.1814 | 0.4093 | 0.9196 | 0.9983 | 1 | 1 | 1.08245219126851 |
| main | HFpEFmeta | GCST90274847 | PLAU | 4 | 55.1319056512752 | 40.4527603101732 | empirical_F_mean | 0.0149134818037851 | 26743 | 456520 | 0.0828 | 0.1551 | 0.4507 | 0.7609 | 0.931 | 0.9861 | 1.15828803078513 |
| sens | HFpEFmeta | GCST90274847 | PLAU | 18 | 29.4940834250598 | 19.6020421436004 | empirical_F_mean | 0.0359647538826839 | 26743 | 456520 | 0.1424 | 0.3113 | 0.8137 | 0.9856 | 0.9997 | 1 | 1.09813700984539 |
| main | HFpEFmeta | GCST90274847 | PLAU | 4 | 55.1319056512752 | 40.4527603101732 | empirical_F_min | 0.0109535663349987 | 26743 | 456520 | 0.071 | 0.1251 | 0.3495 | 0.6283 | 0.8391 | 0.9457 | 1.18841268635112 |
| sens | HFpEFmeta | GCST90274847 | PLAU | 18 | 29.4940834250598 | 19.6020421436004 | empirical_F_min | 0.0239185383104014 | 26743 | 456520 | 0.1086 | 0.2227 | 0.6426 | 0.9223 | 0.9918 | 0.9995 | 1.12213161251652 |
| main | HFpEFmeta | GCST90274847 | PLAU | 4 | 55.1319056512752 | 40.4527603101732 | scenario_1% | 0.01 | 26743 | 456520 | 0.068 | 0.1178 | 0.324 | 0.5892 | 0.805 | 0.9259 | 1.19853882461236 |
| sens | HFpEFmeta | GCST90274847 | PLAU | 18 | 29.4940834250598 | 19.6020421436004 | scenario_1% | 0.01 | 26743 | 456520 | 0.068 | 0.1178 | 0.324 | 0.5892 | 0.805 | 0.9259 | 1.19853882461236 |
| main | HFpEFmeta | GCST90274847 | PLAU | 4 | 55.1319056512752 | 40.4527603101732 | scenario_2% | 0.02 | 26743 | 456520 | 0.0975 | 0.1934 | 0.566 | 0.871 | 0.9787 | 0.9979 | 1.13461769202034 |
| sens | HFpEFmeta | GCST90274847 | PLAU | 18 | 29.4940834250598 | 19.6020421436004 | scenario_2% | 0.02 | 26743 | 456520 | 0.0975 | 0.1934 | 0.566 | 0.871 | 0.9787 | 0.9979 | 1.13461769202034 |
| main | HFpEFmeta | GCST90274847 | PLAU | 4 | 55.1319056512752 | 40.4527603101732 | scenario_5% | 0.05 | 26743 | 456520 | 0.1814 | 0.4093 | 0.9196 | 0.9983 | 1 | 1 | 1.08245219126851 |
| sens | HFpEFmeta | GCST90274847 | PLAU | 18 | 29.4940834250598 | 19.6020421436004 | scenario_5% | 0.05 | 26743 | 456520 | 0.1814 | 0.4093 | 0.9196 | 0.9983 | 1 | 1 | 1.08245219126851 |
| sens | HFpEFmeta | GCST90274786 | S100A12 | 10 | 38.9788213653133 | 19.9511111111111 | empirical_F_mean | 0.0263887869833872 | 26743 | 456520 | 0.1156 | 0.2411 | 0.6853 | 0.9442 | 0.9956 | 0.9998 | 1.11581777008957 |
| sens | HFpEFmeta | GCST90274786 | S100A12 | 10 | 38.9788213653133 | 19.9511111111111 | empirical_F_min | 0.0135243880357521 | 26743 | 456520 | 0.0787 | 0.1446 | 0.4162 | 0.7196 | 0.9064 | 0.9773 | 1.16719017714217 |
| sens | HFpEFmeta | GCST90274786 | S100A12 | 10 | 38.9788213653133 | 19.9511111111111 | scenario_1% | 0.01 | 26743 | 456520 | 0.068 | 0.1178 | 0.324 | 0.5892 | 0.805 | 0.9259 | 1.19853882461236 |
| sens | HFpEFmeta | GCST90274786 | S100A12 | 10 | 38.9788213653133 | 19.9511111111111 | scenario_2% | 0.02 | 26743 | 456520 | 0.0975 | 0.1934 | 0.566 | 0.871 | 0.9787 | 0.9979 | 1.13461769202034 |
| sens | HFpEFmeta | GCST90274786 | S100A12 | 10 | 38.9788213653133 | 19.9511111111111 | scenario_5% | 0.05 | 26743 | 456520 | 0.1814 | 0.4093 | 0.9196 | 0.9983 | 1 | 1 | 1.08245219126851 |
| sens | HFpEFmeta | GCST90274834 | SIRT2 | 5 | 20.6118693831831 | 19.5758501112779 | empirical_F_mean | 0.0069858373438129 | 26743 | 456520 | 0.0585 | 0.0946 | 0.2409 | 0.4469 | 0.6541 | 0.8123 | 1.24527493442896 |
| sens | HFpEFmeta | GCST90274834 | SIRT2 | 5 | 20.6118693831831 | 19.5758501112779 | empirical_F_min | 0.0066351725097662 | 26743 | 456520 | 0.0573 | 0.0918 | 0.231 | 0.4286 | 0.6317 | 0.7921 | 1.25303729235028 |
| sens | HFpEFmeta | GCST90274834 | SIRT2 | 5 | 20.6118693831831 | 19.5758501112779 | scenario_1% | 0.01 | 26743 | 456520 | 0.068 | 0.1178 | 0.324 | 0.5892 | 0.805 | 0.9259 | 1.19853882461236 |
| sens | HFpEFmeta | GCST90274834 | SIRT2 | 5 | 20.6118693831831 | 19.5758501112779 | scenario_2% | 0.02 | 26743 | 456520 | 0.0975 | 0.1934 | 0.566 | 0.871 | 0.9787 | 0.9979 | 1.13461769202034 |
| sens | HFpEFmeta | GCST90274834 | SIRT2 | 5 | 20.6118693831831 | 19.5758501112779 | scenario_5% | 0.05 | 26743 | 456520 | 0.1814 | 0.4093 | 0.9196 | 0.9983 | 1 | 1 | 1.08245219126851 |
| main | HFpEFmeta | GCST90274835 | SLAMF1 | 4 | 79.895593326166 | 35.1479591836735 | empirical_F_mean | 0.0215760617060155 | 26743 | 456520 | 0.102 | 0.2052 | 0.5981 | 0.8945 | 0.9855 | 0.9988 | 1.1291603975819 |
| sens | HFpEFmeta | GCST90274835 | SLAMF1 | 12 | 40.6224398912473 | 19.8092429981635 | empirical_F_mean | 0.0329981545712987 | 26743 | 456520 | 0.1341 | 0.2898 | 0.7798 | 0.9779 | 0.9992 | 1 | 1.10274059232521 |
| main | HFpEFmeta | GCST90274835 | SLAMF1 | 4 | 79.895593326166 | 35.1479591836735 | empirical_F_min | 0.0095205815722365 | 26743 | 456520 | 0.0666 | 0.1141 | 0.311 | 0.5685 | 0.7855 | 0.9136 | 1.2042656107291 |
| sens | HFpEFmeta | GCST90274835 | SLAMF1 | 12 | 40.6224398912473 | 19.8092429981635 | empirical_F_min | 0.0161140177494357 | 26743 | 456520 | 0.0863 | 0.1642 | 0.4795 | 0.7923 | 0.9473 | 0.991 | 1.15161897842796 |
| main | HFpEFmeta | GCST90274835 | SLAMF1 | 4 | 79.895593326166 | 35.1479591836735 | scenario_1% | 0.01 | 26743 | 456520 | 0.068 | 0.1178 | 0.324 | 0.5892 | 0.805 | 0.9259 | 1.19853882461236 |
| sens | HFpEFmeta | GCST90274835 | SLAMF1 | 12 | 40.6224398912473 | 19.8092429981635 | scenario_1% | 0.01 | 26743 | 456520 | 0.068 | 0.1178 | 0.324 | 0.5892 | 0.805 | 0.9259 | 1.19853882461236 |
| main | HFpEFmeta | GCST90274835 | SLAMF1 | 4 | 79.895593326166 | 35.1479591836735 | scenario_2% | 0.02 | 26743 | 456520 | 0.0975 | 0.1934 | 0.566 | 0.871 | 0.9787 | 0.9979 | 1.13461769202034 |
| sens | HFpEFmeta | GCST90274835 | SLAMF1 | 12 | 40.6224398912473 | 19.8092429981635 | scenario_2% | 0.02 | 26743 | 456520 | 0.0975 | 0.1934 | 0.566 | 0.871 | 0.9787 | 0.9979 | 1.13461769202034 |
| main | HFpEFmeta | GCST90274835 | SLAMF1 | 4 | 79.895593326166 | 35.1479591836735 | scenario_5% | 0.05 | 26743 | 456520 | 0.1814 | 0.4093 | 0.9196 | 0.9983 | 1 | 1 | 1.08245219126851 |
| sens | HFpEFmeta | GCST90274835 | SLAMF1 | 12 | 40.6224398912473 | 19.8092429981635 | scenario_5% | 0.05 | 26743 | 456520 | 0.1814 | 0.4093 | 0.9196 | 0.9983 | 1 | 1 | 1.08245219126851 |
| sens | HFpEFmeta | GCST90274837 | STAMBP | 6 | 22.8694197632609 | 19.8739001223705 | empirical_F_mean | 0.0092997446928111 | 26743 | 456520 | 0.0659 | 0.1124 | 0.305 | 0.5587 | 0.776 | 0.9073 | 1.2070704553996 |
| sens | HFpEFmeta | GCST90274837 | STAMBP | 6 | 22.8694197632609 | 19.8739001223705 | empirical_F_min | 0.0080832714231128 | 26743 | 456520 | 0.062 | 0.1031 | 0.2715 | 0.5019 | 0.7173 | 0.8647 | 1.22481527671689 |
| sens | HFpEFmeta | GCST90274837 | STAMBP | 6 | 22.8694197632609 | 19.8739001223705 | scenario_1% | 0.01 | 26743 | 456520 | 0.068 | 0.1178 | 0.324 | 0.5892 | 0.805 | 0.9259 | 1.19853882461236 |
| sens | HFpEFmeta | GCST90274837 | STAMBP | 6 | 22.8694197632609 | 19.8739001223705 | scenario_2% | 0.02 | 26743 | 456520 | 0.0975 | 0.1934 | 0.566 | 0.871 | 0.9787 | 0.9979 | 1.13461769202034 |
| sens | HFpEFmeta | GCST90274837 | STAMBP | 6 | 22.8694197632609 | 19.8739001223705 | scenario_5% | 0.05 | 26743 | 456520 | 0.1814 | 0.4093 | 0.9196 | 0.9983 | 1 | 1 | 1.08245219126851 |
| main | HFpEFmeta | GCST90274836 | SULT1A1 | 3 | 125.464550072996 | 29.8173476454294 | empirical_F_mean | 0.0253336394611918 | 26743 | 456520 | 0.1126 | 0.2333 | 0.6675 | 0.9357 | 0.9943 | 0.9997 | 1.11839479440493 |

| analysis | outcome | gcst | gene | n_iv | mean_F | min_F | R2_source | R2_used | case_n | ctrl_n | power_OR1.03 | power_OR1.05 | power_OR1.10 | power_OR1.15 | power_OR1.20 | power_OR1.25 | OR_at_80pct |
|---|---|---|---|---|---|---|---|---|---|---|---|---|---|---|---|---|---|
| sens | HFpEFmeta | GCST90274836 | SULT1A1 | 14 | 45.2071578147715 | 20.4939737034332 | empirical_F_mean | 0.0428294875105746 | 26743 | 456520 | 0.1615 | 0.3601 | 0.8753 | 0.9948 | 0.9999 | 1 | 1.08945991588856 |
| main | HFpEFmeta | GCST90274836 | SULT1A1 | 3 | 125.464550072996 | 29.8173476454294 | empirical_F_min | 0.0060596904046205 | 26743 | 456520 | 0.0554 | 0.0873 | 0.2148 | 0.3979 | 0.5927 | 0.7551 | 1.26746972985173 |
| sens | HFpEFmeta | GCST90274836 | SULT1A1 | 14 | 45.2071578147715 | 20.4939737034332 | empirical_F_min | 0.0194486188138424 | 26743 | 456520 | 0.0959 | 0.1893 | 0.5544 | 0.8618 | 0.9758 | 0.9974 | 1.1366929381177 |
| main | HFpEFmeta | GCST90274836 | SULT1A1 | 3 | 125.464550072996 | 29.8173476454294 | scenario_1% | 0.01 | 26743 | 456520 | 0.068 | 0.1178 | 0.324 | 0.5892 | 0.805 | 0.9259 | 1.19853882461236 |
| sens | HFpEFmeta | GCST90274836 | SULT1A1 | 14 | 45.2071578147715 | 20.4939737034332 | scenario_1% | 0.01 | 26743 | 456520 | 0.068 | 0.1178 | 0.324 | 0.5892 | 0.805 | 0.9259 | 1.19853882461236 |
| main | HFpEFmeta | GCST90274836 | SULT1A1 | 3 | 125.464550072996 | 29.8173476454294 | scenario_2% | 0.02 | 26743 | 456520 | 0.0975 | 0.1934 | 0.566 | 0.871 | 0.9787 | 0.9979 | 1.13461769202034 |
| sens | HFpEFmeta | GCST90274836 | SULT1A1 | 14 | 45.2071578147715 | 20.4939737034332 | scenario_2% | 0.02 | 26743 | 456520 | 0.0975 | 0.1934 | 0.566 | 0.871 | 0.9787 | 0.9979 | 1.13461769202034 |
| main | HFpEFmeta | GCST90274836 | SULT1A1 | 3 | 125.464550072996 | 29.8173476454294 | scenario_5% | 0.05 | 26743 | 456520 | 0.1814 | 0.4093 | 0.9196 | 0.9983 | 1 | 1 | 1.08245219126851 |
| sens | HFpEFmeta | GCST90274836 | SULT1A1 | 14 | 45.2071578147715 | 20.4939737034332 | scenario_5% | 0.05 | 26743 | 456520 | 0.1814 | 0.4093 | 0.9196 | 0.9983 | 1 | 1 | 1.08245219126851 |
| sens | HFpEFmeta | GCST90274838 | TGFA | 11 | 22.8854633205376 | 19.855936 | empirical_F_mean | 0.0170614741233823 | 26743 | 456520 | 0.089 | 0.1713 | 0.5015 | 0.8146 | 0.9576 | 0.9936 | 1.14690069519073 |
| sens | HFpEFmeta | GCST90274838 | TGFA | 11 | 22.8854633205376 | 19.855936 | empirical_F_min | 0.0148059537015262 | 26743 | 456520 | 0.0825 | 0.1543 | 0.448 | 0.7579 | 0.9294 | 0.9856 | 1.15892821850662 |
| sens | HFpEFmeta | GCST90274838 | TGFA | 11 | 22.8854633205376 | 19.855936 | scenario_1% | 0.01 | 26743 | 456520 | 0.068 | 0.1178 | 0.324 | 0.5892 | 0.805 | 0.9259 | 1.19853882461236 |
| sens | HFpEFmeta | GCST90274838 | TGFA | 11 | 22.8854633205376 | 19.855936 | scenario_2% | 0.02 | 26743 | 456520 | 0.0975 | 0.1934 | 0.566 | 0.871 | 0.9787 | 0.9979 | 1.13461769202034 |
| sens | HFpEFmeta | GCST90274838 | TGFA | 11 | 22.8854633205376 | 19.855936 | scenario_5% | 0.05 | 26743 | 456520 | 0.1814 | 0.4093 | 0.9196 | 0.9983 | 1 | 1 | 1.08245219126851 |
| sens | HFpEFmeta | GCST90274818 | TGFB1 | 16 | 21.6038719167864 | 19.5703697206263 | empirical_F_mean | 0.0234289841092008 | 26743 | 456520 | 0.1072 | 0.2191 | 0.6336 | 0.9171 | 0.9908 | 0.9994 | 1.12350746950852 |
| sens | HFpEFmeta | GCST90274818 | TGFB1 | 16 | 21.6038719167864 | 19.5703697206263 | empirical_F_min | 0.0212266157217234 | 26743 | 456520 | 0.101 | 0.2026 | 0.5912 | 0.8897 | 0.9842 | 0.9987 | 1.13031422704894 |
| sens | HFpEFmeta | GCST90274818 | TGFB1 | 16 | 21.6038719167864 | 19.5703697206263 | scenario_1% | 0.01 | 26743 | 456520 | 0.068 | 0.1178 | 0.324 | 0.5892 | 0.805 | 0.9259 | 1.19853882461236 |
| sens | HFpEFmeta | GCST90274818 | TGFB1 | 16 | 21.6038719167864 | 19.5703697206263 | scenario_2% | 0.02 | 26743 | 456520 | 0.0975 | 0.1934 | 0.566 | 0.871 | 0.9787 | 0.9979 | 1.13461769202034 |
| sens | HFpEFmeta | GCST90274818 | TGFB1 | 16 | 21.6038719167864 | 19.5703697206263 | scenario_5% | 0.05 | 26743 | 456520 | 0.1814 | 0.4093 | 0.9196 | 0.9983 | 1 | 1 | 1.08245219126851 |
| sens | HFpEFmeta | GCST90274839 | TNF | 10 | 21.6423557488305 | 19.7894139273356 | empirical_F_mean | 0.0146691611650715 | 26743 | 456520 | 0.0821 | 0.1532 | 0.4447 | 0.754 | 0.9272 | 0.9848 | 1.15975359068814 |
| sens | HFpEFmeta | GCST90274839 | TNF | 10 | 21.6423557488305 | 19.7894139273356 | empirical_F_min | 0.0134149243675158 | 26743 | 456520 | 0.0784 | 0.1438 | 0.4134 | 0.7162 | 0.9042 | 0.9764 | 1.16795543292842 |
| sens | HFpEFmeta | GCST90274839 | TNF | 10 | 21.6423557488305 | 19.7894139273356 | scenario_1% | 0.01 | 26743 | 456520 | 0.068 | 0.1178 | 0.324 | 0.5892 | 0.805 | 0.9259 | 1.19853882461236 |
| sens | HFpEFmeta | GCST90274839 | TNF | 10 | 21.6423557488305 | 19.7894139273356 | scenario_2% | 0.02 | 26743 | 456520 | 0.0975 | 0.1934 | 0.566 | 0.871 | 0.9787 | 0.9979 | 1.13461769202034 |
| sens | HFpEFmeta | GCST90274839 | TNF | 10 | 21.6423557488305 | 19.7894139273356 | scenario_5% | 0.05 | 26743 | 456520 | 0.1814 | 0.4093 | 0.9196 | 0.9983 | 1 | 1 | 1.08245219126851 |
| sens | HFpEFmeta | GCST90274830 | TNFRSF11B | 7 | 43.6596915888625 | 20.3070020829995 | empirical_F_mean | 0.0206838711435681 | 26743 | 456520 | 0.0994 | 0.1985 | 0.5802 | 0.8817 | 0.982 | 0.9984 | 1.13216792877313 |
| sens | HFpEFmeta | GCST90274830 | TNFRSF11B | 7 | 43.6596915888625 | 20.3070020829995 | empirical_F_min | 0.0096357142351311 | 26743 | 456520 | 0.0669 | 0.115 | 0.3141 | 0.5735 | 0.7903 | 0.9167 | 1.20284644511988 |
| sens | HFpEFmeta | GCST90274830 | TNFRSF11B | 7 | 43.6596915888625 | 20.3070020829995 | scenario_1% | 0.01 | 26743 | 456520 | 0.068 | 0.1178 | 0.324 | 0.5892 | 0.805 | 0.9259 | 1.19853882461236 |
| sens | HFpEFmeta | GCST90274830 | TNFRSF11B | 7 | 43.6596915888625 | 20.3070020829995 | scenario_2% | 0.02 | 26743 | 456520 | 0.0975 | 0.1934 | 0.566 | 0.871 | 0.9787 | 0.9979 | 1.13461769202034 |
| sens | HFpEFmeta | GCST90274830 | TNFRSF11B | 7 | 43.6596915888625 | 20.3070020829995 | scenario_5% | 0.05 | 26743 | 456520 | 0.1814 | 0.4093 | 0.9196 | 0.9983 | 1 | 1 | 1.08245219126851 |
| sens | HFpEFmeta | GCST90274841 | TNFRSF9 | 15 | 29.0490838951711 | 19.9100594530321 | empirical_F_mean | 0.0295193286026649 | 26743 | 456520 | 0.1244 | 0.2643 | 0.7335 | 0.9638 | 0.9981 | 1 | 1.10904654293448 |
| sens | HFpEFmeta | GCST90274841 | TNFRSF9 | 15 | 29.0490838951711 | 19.9100594530321 | empirical_F_min | 0.0202448964637027 | 26743 | 456520 | 0.0982 | 0.1952 | 0.5711 | 0.875 | 0.98 | 0.9981 | 1.13372519112798 |
| sens | HFpEFmeta | GCST90274841 | TNFRSF9 | 15 | 29.0490838951711 | 19.9100594530321 | scenario_1% | 0.01 | 26743 | 456520 | 0.068 | 0.1178 | 0.324 | 0.5892 | 0.805 | 0.9259 | 1.19853882461236 |
| sens | HFpEFmeta | GCST90274841 | TNFRSF9 | 15 | 29.0490838951711 | 19.9100594530321 | scenario_2% | 0.02 | 26743 | 456520 | 0.0975 | 0.1934 | 0.566 | 0.871 | 0.9787 | 0.9979 | 1.13461769202034 |
| sens | HFpEFmeta | GCST90274841 | TNFRSF9 | 15 | 29.0490838951711 | 19.9100594530321 | scenario_5% | 0.05 | 26743 | 456520 | 0.1814 | 0.4093 | 0.9196 | 0.9983 | 1 | 1 | 1.08245219126851 |
| main | HFpEFmeta | GCST90274843 | TNFSF10 | 3 | 101.797601117176 | 30.8119074978455 | empirical_F_mean | 0.0205876345062527 | 26743 | 456520 | 0.0992 | 0.1978 | 0.5782 | 0.8803 | 0.9815 | 0.9983 | 1.13250477399045 |
| sens | HFpEFmeta | GCST90274843 | TNFSF10 | 13 | 39.7156780050726 | 19.6059503477637 | empirical_F_mean | 0.0349521900719166 | 26743 | 456520 | 0.1396 | 0.304 | 0.8027 | 0.9833 | 0.9995 | 1 | 1.09963899251013 |
| main | HFpEFmeta | GCST90274843 | TNFSF10 | 3 | 101.797601117176 | 30.8119074978455 | empirical_F_min | 0.0062613899758886 | 26743 | 456520 | 0.0561 | 0.0889 | 0.2205 | 0.4088 | 0.6067 | 0.7687 | 1.26214514152689 |
| sens | HFpEFmeta | GCST90274843 | TNFSF10 | 13 | 39.7156780050726 | 19.6059503477637 | empirical_F_min | 0.0172779394581727 | 26743 | 456520 | 0.0897 | 0.1729 | 0.5065 | 0.8194 | 0.9597 | 0.9941 | 1.14588182315004 |
| main | HFpEFmeta | GCST90274843 | TNFSF10 | 3 | 101.797601117176 | 30.8119074978455 | scenario_1% | 0.01 | 26743 | 456520 | 0.068 | 0.1178 | 0.324 | 0.5892 | 0.805 | 0.9259 | 1.19853882461236 |
| sens | HFpEFmeta | GCST90274843 | TNFSF10 | 13 | 39.7156780050726 | 19.6059503477637 | scenario_1% | 0.01 | 26743 | 456520 | 0.068 | 0.1178 | 0.324 | 0.5892 | 0.805 | 0.9259 | 1.19853882461236 |
| main | HFpEFmeta | GCST90274843 | TNFSF10 | 3 | 101.797601117176 | 30.8119074978455 | scenario_2% | 0.02 | 26743 | 456520 | 0.0975 | 0.1934 | 0.566 | 0.871 | 0.9787 | 0.9979 | 1.13461769202034 |
| sens | HFpEFmeta | GCST90274843 | TNFSF10 | 13 | 39.7156780050726 | 19.6059503477637 | scenario_2% | 0.02 | 26743 | 456520 | 0.0975 | 0.1934 | 0.566 | 0.871 | 0.9787 | 0.9979 | 1.13461769202034 |
| main | HFpEFmeta | GCST90274843 | TNFSF10 | 3 | 101.797601117176 | 30.8119074978455 | scenario_5% | 0.05 | 26743 | 456520 | 0.1814 | 0.4093 | 0.9196 | 0.9983 | 1 | 1 | 1.08245219126851 |
| sens | HFpEFmeta | GCST90274843 | TNFSF10 | 13 | 39.7156780050726 | 19.6059503477637 | scenario_5% | 0.05 | 26743 | 456520 | 0.1814 | 0.4093 | 0.9196 | 0.9983 | 1 | 1 | 1.08245219126851 |
| main | HFpEFmeta | GCST90274844 | TNFSF11 | 3 | 125.860629074053 | 87.4869946492271 | empirical_F_mean | 0.0254129377471277 | 26743 | 456520 | 0.1128 | 0.2339 | 0.6689 | 0.9364 | 0.9944 | 0.9997 | 1.11819522877206 |
| sens | HFpEFmeta | GCST90274844 | TNFSF11 | 16 | 40.9599670375742 | 19.6500334150145 | empirical_F_mean | 0.0443620962937333 | 26743 | 456520 | 0.1657 | 0.3708 | 0.8863 | 0.9959 | 1 | 1 | 1.08781456302734 |
| main | HFpEFmeta | GCST90274844 | TNFSF11 | 3 | 125.860629074053 | 87.4869946492271 | empirical_F_min | 0.0177105310084247 | 26743 | 456520 | 0.0909 | 0.1762 | 0.5163 | 0.8287 | 0.9635 | 0.995 | 1.14390629424354 |
| sens | HFpEFmeta | GCST90274844 | TNFSF11 | 16 | 40.9599670375742 | 19.6500334150145 | empirical_F_min | 0.021312906280183 | 26743 | 456520 | 0.1012 | 0.2032 | 0.5929 | 0.8909 | 0.9845 | 0.9987 | 1.13002649131953 |
| main | HFpEFmeta | GCST90274844 | TNFSF11 | 3 | 125.860629074053 | 87.4869946492271 | scenario_1% | 0.01 | 26743 | 456520 | 0.068 | 0.1178 | 0.324 | 0.5892 | 0.805 | 0.9259 | 1.19853882461236 |
| sens | HFpEFmeta | GCST90274844 | TNFSF11 | 16 | 40.9599670375742 | 19.6500334150145 | scenario_1% | 0.01 | 26743 | 456520 | 0.068 | 0.1178 | 0.324 | 0.5892 | 0.805 | 0.9259 | 1.19853882461236 |
| main | HFpEFmeta | GCST90274844 | TNFSF11 | 3 | 125.860629074053 | 87.4869946492271 | scenario_2% | 0.02 | 26743 | 456520 | 0.0975 | 0.1934 | 0.566 | 0.871 | 0.9787 | 0.9979 | 1.13461769202034 |
| sens | HFpEFmeta | GCST90274844 | TNFSF11 | 16 | 40.9599670375742 | 19.6500334150145 | scenario_2% | 0.02 | 26743 | 456520 | 0.0975 | 0.1934 | 0.566 | 0.871 | 0.9787 | 0.9979 | 1.13461769202034 |
| main | HFpEFmeta | GCST90274844 | TNFSF11 | 3 | 125.860629074053 | 87.4869946492271 | scenario_5% | 0.05 | 26743 | 456520 | 0.1814 | 0.4093 | 0.9196 | 0.9983 | 1 | 1 | 1.08245219126851 |
| sens | HFpEFmeta | GCST90274844 | TNFSF11 | 16 | 40.9599670375742 | 19.6500334150145 | scenario_5% | 0.05 | 26743 | 456520 | 0.1814 | 0.4093 | 0.9196 | 0.9983 | 1 | 1 | 1.08245219126851 |
| main | HFpEFmeta | GCST90274846 | TNFSF12 | 3 | 50.6837419398549 | 30.647296 | empirical_F_mean | 0.0102857659998625 | 26743 | 456520 | 0.0689 | 0.12 | 0.3317 | 0.6012 | 0.8158 | 0.9324 | 1.19533956350229 |
| sens | HFpEFmeta | GCST90274846 | TNFSF12 | 19 | 26.1317438692061 | 19.569376615915 | empirical_F_mean | 0.0336426820231614 | 26743 | 456520 | 0.1359 | 0.2945 | 0.7876 | 0.9798 | 0.9993 | 1 | 1.10168627325022 |
| main | HFpEFmeta | GCST90274846 | TNFSF12 | 3 | 50.6837419398549 | 30.647296 | empirical_F_min | 0.0062280081720107 | 26743 | 456520 | 0.056 | 0.0886 | 0.2196 | 0.407 | 0.6044 | 0.7665 | 1.26300528402148 |
| sens | HFpEFmeta | GCST90274846 | TNFSF12 | 19 | 26.1317438692061 | 19.569376615915 | empirical_F_min | 0.0252053287490746 | 26743 | 456520 | 0.1123 | 0.2323 | 0.6653 | 0.9346 | 0.9941 | 0.9997 | 1.11871981867059 |
| main | HFpEFmeta | GCST90274846 | TNFSF12 | 3 | 50.6837419398549 | 30.647296 | scenario_1% | 0.01 | 26743 | 456520 | 0.068 | 0.1178 | 0.324 | 0.5892 | 0.805 | 0.9259 | 1.19853882461236 |
| sens | HFpEFmeta | GCST90274846 | TNFSF12 | 19 | 26.1317438692061 | 19.569376615915 | scenario_1% | 0.01 | 26743 | 456520 | 0.068 | 0.1178 | 0.324 | 0.5892 | 0.805 | 0.9259 | 1.19853882461236 |
| main | HFpEFmeta | GCST90274846 | TNFSF12 | 3 | 50.6837419398549 | 30.647296 | scenario_2% | 0.02 | 26743 | 456520 | 0.0975 | 0.1934 | 0.566 | 0.871 | 0.9787 | 0.9979 | 1.13461769202034 |
| sens | HFpEFmeta | GCST90274846 | TNFSF12 | 19 | 26.1317438692061 | 19.569376615915 | scenario_2% | 0.02 | 26743 | 456520 | 0.0975 | 0.1934 | 0.566 | 0.871 | 0.9787 | 0.9979 | 1.13461769202034 |

| analysis | outcome | gcst | gene | n_iv | mean_F | min_F | R2_source | R2_used | case_n | ctrl_n | power_OR1.03 | power_OR1.05 | power_OR1.10 | power_OR1.15 | power_OR1.20 | power_OR1.25 | OR_at_80pct |
|---|---|---|---|---|---|---|---|---|---|---|---|---|---|---|---|---|---|
| main | HFpEFmeta | GCST90274846 | TNFSF12 | 3 | 50.6837419398549 | 30.647296 | scenario_5% | 0.05 | 26743 | 456520 | 0.1814 | 0.4093 | 0.9196 | 0.9983 | 1 | 1 | 1.08245219126851 |
| sens | HFpEFmeta | GCST90274846 | TNFSF12 | 19 | 26.1317438692061 | 19.569376615915 | scenario_5% | 0.05 | 26743 | 456520 | 0.1814 | 0.4093 | 0.9196 | 0.9983 | 1 | 1 | 1.08245219126851 |
| sens | HFpEFmeta | GCST90274842 | TNFSF14 | 12 | 46.8295750591978 | 20.0490086879038 | empirical_F_mean | 0.0380243170040157 | 26743 | 456520 | 0.1481 | 0.3261 | 0.8345 | 0.9894 | 0.9998 | 1 | 1.09527716438621 |
| sens | HFpEFmeta | GCST90274842 | TNFSF14 | 12 | 46.8295750591978 | 20.0490086879038 | empirical_F_min | 0.0163087923659389 | 26743 | 456520 | 0.0868 | 0.1656 | 0.484 | 0.7971 | 0.9496 | 0.9916 | 1.15061290286872 |
| sens | HFpEFmeta | GCST90274842 | TNFSF14 | 12 | 46.8295750591978 | 20.0490086879038 | scenario_1% | 0.01 | 26743 | 456520 | 0.068 | 0.1178 | 0.324 | 0.5892 | 0.805 | 0.9259 | 1.19853882461236 |
| sens | HFpEFmeta | GCST90274842 | TNFSF14 | 12 | 46.8295750591978 | 20.0490086879038 | scenario_2% | 0.02 | 26743 | 456520 | 0.0975 | 0.1934 | 0.566 | 0.871 | 0.9787 | 0.9979 | 1.13461769202034 |
| sens | HFpEFmeta | GCST90274842 | TNFSF14 | 12 | 46.8295750591978 | 20.0490086879038 | scenario_5% | 0.05 | 26743 | 456520 | 0.1814 | 0.4093 | 0.9196 | 0.9983 | 1 | 1 | 1.08245219126851 |
| sens | HFpEFmeta | GCST90274845 | TSLP | 9 | 21.3295769216708 | 19.6714585166399 | empirical_F_mean | 0.0130117199167926 | 26743 | 456520 | 0.0772 | 0.1407 | 0.4032 | 0.703 | 0.8955 | 0.9729 | 1.17086505093452 |
| sens | HFpEFmeta | GCST90274845 | TSLP | 9 | 21.3295769216708 | 19.6714585166399 | empirical_F_min | 0.0120015638327917 | 26743 | 456520 | 0.0741 | 0.133 | 0.3771 | 0.668 | 0.8705 | 0.9617 | 1.17885431710385 |
| sens | HFpEFmeta | GCST90274845 | TSLP | 9 | 21.3295769216708 | 19.6714585166399 | scenario_1% | 0.01 | 26743 | 456520 | 0.068 | 0.1178 | 0.324 | 0.5892 | 0.805 | 0.9259 | 1.19853882461236 |
| sens | HFpEFmeta | GCST90274845 | TSLP | 9 | 21.3295769216708 | 19.6714585166399 | scenario_2% | 0.02 | 26743 | 456520 | 0.0975 | 0.1934 | 0.566 | 0.871 | 0.9787 | 0.9979 | 1.13461769202034 |
| sens | HFpEFmeta | GCST90274845 | TSLP | 9 | 21.3295769216708 | 19.6714585166399 | scenario_5% | 0.05 | 26743 | 456520 | 0.1814 | 0.4093 | 0.9196 | 0.9983 | 1 | 1 | 1.08245219126851 |
| sens | HFpEFmeta | GCST90274848 | VEGFA | 16 | 25.8485656740253 | 19.634066587396 | empirical_F_mean | 0.0280242102325378 | 26743 | 456520 | 0.1202 | 0.2532 | 0.7113 | 0.9554 | 0.9971 | 0.9999 | 1.11213115734311 |
| sens | HFpEFmeta | GCST90274848 | VEGFA | 16 | 25.8485656740253 | 19.634066587396 | empirical_F_min | 0.0212956113187405 | 26743 | 456520 | 0.1012 | 0.2031 | 0.5925 | 0.8906 | 0.9844 | 0.9987 | 1.13008401172506 |
| sens | HFpEFmeta | GCST90274848 | VEGFA | 16 | 25.8485656740253 | 19.634066587396 | scenario_1% | 0.01 | 26743 | 456520 | 0.068 | 0.1178 | 0.324 | 0.5892 | 0.805 | 0.9259 | 1.19853882461236 |
| sens | HFpEFmeta | GCST90274848 | VEGFA | 16 | 25.8485656740253 | 19.634066587396 | scenario_2% | 0.02 | 26743 | 456520 | 0.0975 | 0.1934 | 0.566 | 0.871 | 0.9787 | 0.9979 | 1.13461769202034 |
| sens | HFpEFmeta | GCST90274848 | VEGFA | 16 | 25.8485656740253 | 19.634066587396 | scenario_5% | 0.05 | 26743 | 456520 | 0.1814 | 0.4093 | 0.9196 | 0.9983 | 1 | 1 | 1.08245219126851 |
| sens | HFrEFmeta | GCST90274759 | ADA | 5 | 47.5149072720538 | 19.8512971476825 | empirical_F_mean | 0.0160745828162042 | 26743 | 456520 | 0.0862 | 0.1639 | 0.4785 | 0.7914 | 0.9469 | 0.9908 | 1.15182505654061 |
| sens | HFrEFmeta | GCST90274759 | ADA | 5 | 47.5149072720538 | 19.8512971476825 | empirical_F_min | 0.0067284087765719 | 26743 | 456520 | 0.0576 | 0.0926 | 0.2337 | 0.4335 | 0.6378 | 0.7977 | 1.250904425408 |
| sens | HFrEFmeta | GCST90274759 | ADA | 5 | 47.5149072720538 | 19.8512971476825 | scenario_1% | 0.01 | 26743 | 456520 | 0.068 | 0.1178 | 0.324 | 0.5892 | 0.805 | 0.9259 | 1.19853882461236 |
| sens | HFrEFmeta | GCST90274759 | ADA | 5 | 47.5149072720538 | 19.8512971476825 | scenario_2% | 0.02 | 26743 | 456520 | 0.0975 | 0.1934 | 0.566 | 0.871 | 0.9787 | 0.9979 | 1.13461769202034 |
| sens | HFrEFmeta | GCST90274759 | ADA | 5 | 47.5149072720538 | 19.8512971476825 | scenario_5% | 0.05 | 26743 | 456520 | 0.1814 | 0.4093 | 0.9196 | 0.9983 | 1 | 1 | 1.08245219126851 |
| sens | HFrEFmeta | GCST90274760 | ARTN | 14 | 21.6411293552155 | 19.6304113916806 | empirical_F_mean | 0.0205356635908805 | 26743 | 456520 | 0.099 | 0.1974 | 0.5771 | 0.8795 | 0.9813 | 0.9983 | 1.1326877333505 |
| sens | HFrEFmeta | GCST90274760 | ARTN | 14 | 21.6411293552155 | 19.6304113916806 | empirical_F_min | 0.0186301955661321 | 26743 | 456520 | 0.0936 | 0.1831 | 0.5367 | 0.847 | 0.9706 | 0.9964 | 1.13995464391309 |
| sens | HFrEFmeta | GCST90274760 | ARTN | 14 | 21.6411293552155 | 19.6304113916806 | scenario_1% | 0.01 | 26743 | 456520 | 0.068 | 0.1178 | 0.324 | 0.5892 | 0.805 | 0.9259 | 1.19853882461236 |
| sens | HFrEFmeta | GCST90274760 | ARTN | 14 | 21.6411293552155 | 19.6304113916806 | scenario_2% | 0.02 | 26743 | 456520 | 0.0975 | 0.1934 | 0.566 | 0.871 | 0.9787 | 0.9979 | 1.13461769202034 |
| sens | HFrEFmeta | GCST90274760 | ARTN | 14 | 21.6411293552155 | 19.6304113916806 | scenario_5% | 0.05 | 26743 | 456520 | 0.1814 | 0.4093 | 0.9196 | 0.9983 | 1 | 1 | 1.08245219126851 |
| sens | HFrEFmeta | GCST90274761 | AXIN1 | 4 | 21.4448386560193 | 19.5613260663934 | empirical_F_mean | 0.0058141915709966 | 26743 | 456520 | 0.0546 | 0.0854 | 0.2079 | 0.3845 | 0.5752 | 0.7378 | 1.27439105965388 |
| sens | HFrEFmeta | GCST90274761 | AXIN1 | 4 | 21.4448386560193 | 19.5613260663934 | empirical_F_min | 0.005304204926926 | 26743 | 456520 | 0.0528 | 0.0813 | 0.1935 | 0.3563 | 0.5371 | 0.6985 | 1.29058626615285 |
| sens | HFrEFmeta | GCST90274761 | AXIN1 | 4 | 21.4448386560193 | 19.5613260663934 | scenario_1% | 0.01 | 26743 | 456520 | 0.068 | 0.1178 | 0.324 | 0.5892 | 0.805 | 0.9259 | 1.19853882461236 |
| sens | HFrEFmeta | GCST90274761 | AXIN1 | 4 | 21.4448386560193 | 19.5613260663934 | scenario_2% | 0.02 | 26743 | 456520 | 0.0975 | 0.1934 | 0.566 | 0.871 | 0.9787 | 0.9979 | 1.13461769202034 |
| sens | HFrEFmeta | GCST90274761 | AXIN1 | 4 | 21.4448386560193 | 19.5613260663934 | scenario_5% | 0.05 | 26743 | 456520 | 0.1814 | 0.4093 | 0.9196 | 0.9983 | 1 | 1 | 1.08245219126851 |
| sens | HFrEFmeta | GCST90274763 | CASP8 | 9 | 21.2538369968349 | 19.7960512497375 | empirical_F_mean | 0.0129655827172056 | 26743 | 456520 | 0.077 | 0.1404 | 0.402 | 0.7015 | 0.8945 | 0.9725 | 1.17120744802734 |
| sens | HFrEFmeta | GCST90274763 | CASP8 | 9 | 21.2538369968349 | 19.7960512497375 | empirical_F_min | 0.012077475897082 | 26743 | 456520 | 0.0744 | 0.1336 | 0.3791 | 0.6707 | 0.8726 | 0.9627 | 1.17821572558093 |
| sens | HFrEFmeta | GCST90274763 | CASP8 | 9 | 21.2538369968349 | 19.7960512497375 | scenario_1% | 0.01 | 26743 | 456520 | 0.068 | 0.1178 | 0.324 | 0.5892 | 0.805 | 0.9259 | 1.19853882461236 |
| sens | HFrEFmeta | GCST90274763 | CASP8 | 9 | 21.2538369968349 | 19.7960512497375 | scenario_2% | 0.02 | 26743 | 456520 | 0.0975 | 0.1934 | 0.566 | 0.871 | 0.9787 | 0.9979 | 1.13461769202034 |
| sens | HFrEFmeta | GCST90274763 | CASP8 | 9 | 21.2538369968349 | 19.7960512497375 | scenario_5% | 0.05 | 26743 | 456520 | 0.1814 | 0.4093 | 0.9196 | 0.9983 | 1 | 1 | 1.08245219126851 |
| main | HFrEFmeta | GCST90274764 | CCL11 | 3 | 40.5752354404604 | 37.8271242014812 | empirical_F_mean | 0.0082399787702114 | 26743 | 456520 | 0.0625 | 0.1043 | 0.2758 | 0.5095 | 0.7255 | 0.871 | 1.22228003394324 |
| sens | HFrEFmeta | GCST90274764 | CCL11 | 11 | 26.4288822621784 | 19.642624 | empirical_F_mean | 0.0196984182532715 | 26743 | 456520 | 0.0966 | 0.1911 | 0.5597 | 0.866 | 0.9772 | 0.9976 | 1.1357411962341 |
| main | HFrEFmeta | GCST90274764 | CCL11 | 3 | 40.5752354404604 | 37.8271242014812 | empirical_F_min | 0.0076833243646092 | 26743 | 456520 | 0.0608 | 0.1 | 0.2604 | 0.4823 | 0.6954 | 0.8473 | 1.2316861618132 |
| sens | HFrEFmeta | GCST90274764 | CCL11 | 11 | 26.4288822621784 | 19.642624 | empirical_F_min | 0.0146471053771645 | 26743 | 456520 | 0.082 | 0.1531 | 0.4441 | 0.7534 | 0.9268 | 0.9847 | 1.15988784228771 |
| main | HFrEFmeta | GCST90274764 | CCL11 | 3 | 40.5752354404604 | 37.8271242014812 | scenario_1% | 0.01 | 26743 | 456520 | 0.068 | 0.1178 | 0.324 | 0.5892 | 0.805 | 0.9259 | 1.19853882461236 |
| sens | HFrEFmeta | GCST90274764 | CCL11 | 11 | 26.4288822621784 | 19.642624 | scenario_1% | 0.01 | 26743 | 456520 | 0.068 | 0.1178 | 0.324 | 0.5892 | 0.805 | 0.9259 | 1.19853882461236 |
| main | HFrEFmeta | GCST90274764 | CCL11 | 3 | 40.5752354404604 | 37.8271242014812 | scenario_2% | 0.02 | 26743 | 456520 | 0.0975 | 0.1934 | 0.566 | 0.871 | 0.9787 | 0.9979 | 1.13461769202034 |
| sens | HFrEFmeta | GCST90274764 | CCL11 | 11 | 26.4288822621784 | 19.642624 | scenario_2% | 0.02 | 26743 | 456520 | 0.0975 | 0.1934 | 0.566 | 0.871 | 0.9787 | 0.9979 | 1.13461769202034 |
| main | HFrEFmeta | GCST90274764 | CCL11 | 3 | 40.5752354404604 | 37.8271242014812 | scenario_5% | 0.05 | 26743 | 456520 | 0.1814 | 0.4093 | 0.9196 | 0.9983 | 1 | 1 | 1.08245219126851 |
| sens | HFrEFmeta | GCST90274764 | CCL11 | 11 | 26.4288822621784 | 19.642624 | scenario_5% | 0.05 | 26743 | 456520 | 0.1814 | 0.4093 | 0.9196 | 0.9983 | 1 | 1 | 1.08245219126851 |
| main | HFrEFmeta | GCST90274824 | CCL13 | 4 | 178.038920891456 | 81.5422579003901 | empirical_F_mean | 0.0477635026537707 | 26743 | 456520 | 0.1752 | 0.3942 | 0.9077 | 0.9976 | 1 | 1 | 1.08446126954707 |
| sens | HFrEFmeta | GCST90274824 | CCL13 | 14 | 66.4025968374256 | 19.7185681451416 | empirical_F_mean | 0.0628200476126141 | 26743 | 456520 | 0.2167 | 0.492 | 0.9648 | 0.9998 | 1 | 1 | 1.07315896993091 |
| main | HFrEFmeta | GCST90274824 | CCL13 | 4 | 178.038920891456 | 81.5422579003901 | empirical_F_min | 0.022018300952131 | 26743 | 456520 | 0.1032 | 0.2085 | 0.6068 | 0.9004 | 0.987 | 0.999 | 1.12774234060495 |
| sens | HFrEFmeta | GCST90274824 | CCL13 | 14 | 66.4025968374256 | 19.7185681451416 | empirical_F_min | 0.0187137486901429 | 26743 | 456520 | 0.0938 | 0.1837 | 0.5385 | 0.8485 | 0.9711 | 0.9965 | 1.13961120832009 |
| main | HFrEFmeta | GCST90274824 | CCL13 | 4 | 178.038920891456 | 81.5422579003901 | scenario_1% | 0.01 | 26743 | 456520 | 0.068 | 0.1178 | 0.324 | 0.5892 | 0.805 | 0.9259 | 1.19853882461236 |
| sens | HFrEFmeta | GCST90274824 | CCL13 | 14 | 66.4025968374256 | 19.7185681451416 | scenario_1% | 0.01 | 26743 | 456520 | 0.068 | 0.1178 | 0.324 | 0.5892 | 0.805 | 0.9259 | 1.19853882461236 |
| main | HFrEFmeta | GCST90274824 | CCL13 | 4 | 178.038920891456 | 81.5422579003901 | scenario_2% | 0.02 | 26743 | 456520 | 0.0975 | 0.1934 | 0.566 | 0.871 | 0.9787 | 0.9979 | 1.13461769202034 |
| sens | HFrEFmeta | GCST90274824 | CCL13 | 14 | 66.4025968374256 | 19.7185681451416 | scenario_2% | 0.02 | 26743 | 456520 | 0.0975 | 0.1934 | 0.566 | 0.871 | 0.9787 | 0.9979 | 1.13461769202034 |
| main | HFrEFmeta | GCST90274824 | CCL13 | 4 | 178.038920891456 | 81.5422579003901 | scenario_5% | 0.05 | 26743 | 456520 | 0.1814 | 0.4093 | 0.9196 | 0.9983 | 1 | 1 | 1.08245219126851 |
| sens | HFrEFmeta | GCST90274824 | CCL13 | 14 | 66.4025968374256 | 19.7185681451416 | scenario_5% | 0.05 | 26743 | 456520 | 0.1814 | 0.4093 | 0.9196 | 0.9983 | 1 | 1 | 1.08245219126851 |
| main | HFrEFmeta | GCST90274765 | CCL19 | 3 | 181.950528382943 | 74.162491349481 | empirical_F_mean | 0.0366000667703712 | 26743 | 456520 | 0.1442 | 0.3159 | 0.8204 | 0.9869 | 0.9997 | 1 | 1.09722794684438 |
| sens | HFrEFmeta | GCST90274765 | CCL19 | 17 | 49.8148378431819 | 19.7910913872452 | empirical_F_mean | 0.0572901401231228 | 26743 | 456520 | 0.2015 | 0.4572 | 0.9495 | 0.9995 | 1 | 1 | 1.07677025886733 |
| main | HFrEFmeta | GCST90274765 | CCL19 | 3 | 181.950528382943 | 74.162491349481 | empirical_F_min | 0.0150266805580738 | 26743 | 456520 | 0.0831 | 0.1559 | 0.4534 | 0.764 | 0.9328 | 0.9866 | 1.1576226028277 |
| sens | HFrEFmeta | GCST90274765 | CCL19 | 17 | 49.8148378431819 | 19.7910913872452 | empirical_F_min | 0.0228073019404133 | 26743 | 456520 | 0.1055 | 0.2144 | 0.622 | 0.9101 | 0.9893 | 0.9993 | 1.12532219243125 |
| main | HFrEFmeta | GCST90274765 | CCL19 | 3 | 181.950528382943 | 74.162491349481 | scenario_1% | 0.01 | 26743 | 456520 | 0.068 | 0.1178 | 0.324 | 0.5892 | 0.805 | 0.9259 | 1.19853882461236 |

| analysis | outcome | gcst | gene | n_iv | mean_F | min_F | R2_source | R2_used | case_n | ctrl_n | power_OR1.03 | power_OR1.05 | power_OR1.10 | power_OR1.15 | power_OR1.20 | power_OR1.25 | OR_at_80pct |
|---|---|---|---|---|---|---|---|---|---|---|---|---|---|---|---|---|---|
| sens | HFrEFmeta | GCST90274765 | CCL19 | 17 | 49.8148378431819 | 19.7910913872452 | scenario_1% | 0.01 | 26743 | 456520 | 0.068 | 0.1178 | 0.324 | 0.5892 | 0.805 | 0.9259 | 1.19853882461236 |
| main | HFrEFmeta | GCST90274765 | CCL19 | 3 | 181.950528382943 | 74.162491349481 | scenario_2% | 0.02 | 26743 | 456520 | 0.0975 | 0.1934 | 0.566 | 0.871 | 0.9787 | 0.9979 | 1.13461769202034 |
| sens | HFrEFmeta | GCST90274765 | CCL19 | 17 | 49.8148378431819 | 19.7910913872452 | scenario_2% | 0.02 | 26743 | 456520 | 0.0975 | 0.1934 | 0.566 | 0.871 | 0.9787 | 0.9979 | 1.13461769202034 |
| main | HFrEFmeta | GCST90274765 | CCL19 | 3 | 181.950528382943 | 74.162491349481 | scenario_5% | 0.05 | 26743 | 456520 | 0.1814 | 0.4093 | 0.9196 | 0.9983 | 1 | 1 | 1.08245219126851 |
| sens | HFrEFmeta | GCST90274765 | CCL19 | 17 | 49.8148378431819 | 19.7910913872452 | scenario_5% | 0.05 | 26743 | 456520 | 0.1814 | 0.4093 | 0.9196 | 0.9983 | 1 | 1 | 1.08245219126851 |
| main | HFrEFmeta | GCST90274821 | CCL2 | 3 | 168.886277333147 | 51.7432384718593 | empirical_F_mean | 0.0340019259639715 | 26743 | 456520 | 0.1369 | 0.2971 | 0.7918 | 0.9808 | 0.9994 | 1 | 1.10111230707896 |
| sens | HFrEFmeta | GCST90274821 | CCL2 | 13 | 55.7372073284797 | 19.598030551698 | empirical_F_mean | 0.0489989567106419 | 26743 | 456520 | 0.1786 | 0.4026 | 0.9145 | 0.998 | 1 | 1 | 1.08333359535891 |
| main | HFrEFmeta | GCST90274821 | CCL2 | 3 | 168.886277333147 | 51.7432384718593 | empirical_F_min | 0.0105000278286505 | 26743 | 456520 | 0.0696 | 0.1216 | 0.3374 | 0.6101 | 0.8236 | 0.937 | 1.19303692427908 |
| sens | HFrEFmeta | GCST90274821 | CCL2 | 13 | 55.7372073284797 | 19.598030551698 | empirical_F_min | 0.0172709693312153 | 26743 | 456520 | 0.0896 | 0.1729 | 0.5063 | 0.8193 | 0.9596 | 0.9941 | 1.14591430820549 |
| main | HFrEFmeta | GCST90274821 | CCL2 | 3 | 168.886277333147 | 51.7432384718593 | scenario_1% | 0.01 | 26743 | 456520 | 0.068 | 0.1178 | 0.324 | 0.5892 | 0.805 | 0.9259 | 1.19853882461236 |
| sens | HFrEFmeta | GCST90274821 | CCL2 | 13 | 55.7372073284797 | 19.598030551698 | scenario_1% | 0.01 | 26743 | 456520 | 0.068 | 0.1178 | 0.324 | 0.5892 | 0.805 | 0.9259 | 1.19853882461236 |
| main | HFrEFmeta | GCST90274821 | CCL2 | 3 | 168.886277333147 | 51.7432384718593 | scenario_2% | 0.02 | 26743 | 456520 | 0.0975 | 0.1934 | 0.566 | 0.871 | 0.9787 | 0.9979 | 1.13461769202034 |
| sens | HFrEFmeta | GCST90274821 | CCL2 | 13 | 55.7372073284797 | 19.598030551698 | scenario_2% | 0.02 | 26743 | 456520 | 0.0975 | 0.1934 | 0.566 | 0.871 | 0.9787 | 0.9979 | 1.13461769202034 |
| main | HFrEFmeta | GCST90274821 | CCL2 | 3 | 168.886277333147 | 51.7432384718593 | scenario_5% | 0.05 | 26743 | 456520 | 0.1814 | 0.4093 | 0.9196 | 0.9983 | 1 | 1 | 1.08245219126851 |
| sens | HFrEFmeta | GCST90274821 | CCL2 | 13 | 55.7372073284797 | 19.598030551698 | scenario_5% | 0.05 | 26743 | 456520 | 0.1814 | 0.4093 | 0.9196 | 0.9983 | 1 | 1 | 1.08245219126851 |
| sens | HFrEFmeta | GCST90274766 | CCL20 | 16 | 26.3564236381893 | 19.862978204542 | empirical_F_mean | 0.0285738307238328 | 26743 | 456520 | 0.1217 | 0.2573 | 0.7196 | 0.9587 | 0.9975 | 0.9999 | 1.11096778746527 |
| sens | HFrEFmeta | GCST90274766 | CCL20 | 16 | 26.3564236381893 | 19.862978204542 | empirical_F_min | 0.0215435604128254 | 26743 | 456520 | 0.1019 | 0.205 | 0.5975 | 0.8941 | 0.9854 | 0.9988 | 1.12926644833993 |
| sens | HFrEFmeta | GCST90274766 | CCL20 | 16 | 26.3564236381893 | 19.862978204542 | scenario_1% | 0.01 | 26743 | 456520 | 0.068 | 0.1178 | 0.324 | 0.5892 | 0.805 | 0.9259 | 1.19853882461236 |
| sens | HFrEFmeta | GCST90274766 | CCL20 | 16 | 26.3564236381893 | 19.862978204542 | scenario_2% | 0.02 | 26743 | 456520 | 0.0975 | 0.1934 | 0.566 | 0.871 | 0.9787 | 0.9979 | 1.13461769202034 |
| sens | HFrEFmeta | GCST90274766 | CCL20 | 16 | 26.3564236381893 | 19.862978204542 | scenario_5% | 0.05 | 26743 | 456520 | 0.1814 | 0.4093 | 0.9196 | 0.9983 | 1 | 1 | 1.08245219126851 |
| main | HFrEFmeta | GCST90274767 | CCL23 | 3 | 383.69513350851 | 29.7904682622269 | empirical_F_mean | 0.0761516682070282 | 26743 | 456520 | 0.2532 | 0.5699 | 0.9858 | 1 | 1 | 1 | 1.0661788460525 |
| sens | HFrEFmeta | GCST90274767 | CCL23 | 13 | 105.800134119843 | 19.7771828937802 | empirical_F_mean | 0.0926957993183365 | 26743 | 456520 | 0.2979 | 0.6542 | 0.9956 | 1 | 1 | 1 | 1.05976282484543 |
| main | HFrEFmeta | GCST90274767 | CCL23 | 3 | 383.69513350851 | 29.7904682622269 | empirical_F_min | 0.0060542388119401 | 26743 | 456520 | 0.0554 | 0.0873 | 0.2147 | 0.3976 | 0.5923 | 0.7548 | 1.26761800108757 |
| sens | HFrEFmeta | GCST90274767 | CCL23 | 13 | 105.800134119843 | 19.7771828937802 | empirical_F_min | 0.017428637541874 | 26743 | 456520 | 0.0901 | 0.1741 | 0.5099 | 0.8227 | 0.961 | 0.9944 | 1.14518462522098 |
| main | HFrEFmeta | GCST90274767 | CCL23 | 3 | 383.69513350851 | 29.7904682622269 | scenario_1% | 0.01 | 26743 | 456520 | 0.068 | 0.1178 | 0.324 | 0.5892 | 0.805 | 0.9259 | 1.19853882461236 |
| sens | HFrEFmeta | GCST90274767 | CCL23 | 13 | 105.800134119843 | 19.7771828937802 | scenario_1% | 0.01 | 26743 | 456520 | 0.068 | 0.1178 | 0.324 | 0.5892 | 0.805 | 0.9259 | 1.19853882461236 |
| main | HFrEFmeta | GCST90274767 | CCL23 | 3 | 383.69513350851 | 29.7904682622269 | scenario_2% | 0.02 | 26743 | 456520 | 0.0975 | 0.1934 | 0.566 | 0.871 | 0.9787 | 0.9979 | 1.13461769202034 |
| sens | HFrEFmeta | GCST90274767 | CCL23 | 13 | 105.800134119843 | 19.7771828937802 | scenario_2% | 0.02 | 26743 | 456520 | 0.0975 | 0.1934 | 0.566 | 0.871 | 0.9787 | 0.9979 | 1.13461769202034 |
| main | HFrEFmeta | GCST90274767 | CCL23 | 3 | 383.69513350851 | 29.7904682622269 | scenario_5% | 0.05 | 26743 | 456520 | 0.1814 | 0.4093 | 0.9196 | 0.9983 | 1 | 1 | 1.08245219126851 |
| sens | HFrEFmeta | GCST90274767 | CCL23 | 13 | 105.800134119843 | 19.7771828937802 | scenario_5% | 0.05 | 26743 | 456520 | 0.1814 | 0.4093 | 0.9196 | 0.9983 | 1 | 1 | 1.08245219126851 |
| main | HFrEFmeta | GCST90274768 | CCL25 | 4 | 778.881661853397 | 61.9022234989946 | empirical_F_mean | 0.200860706395288 | 26743 | 456520 | 0.5574 | 0.9345 | 1 | 1 | 1 | 1 | 1.04015604643994 |
| sens | HFrEFmeta | GCST90274768 | CCL25 | 17 | 200.413678774267 | 19.6788964893437 | empirical_F_mean | 0.228163551616942 | 26743 | 456520 | 0.6114 | 0.9589 | 1 | 1 | 1 | 1 | 1.03762477145624 |
| main | HFrEFmeta | GCST90274768 | CCL25 | 4 | 778.881661853397 | 61.9022234989946 | empirical_F_min | 0.0167372266123721 | 26743 | 456520 | 0.0881 | 0.1689 | 0.494 | 0.8072 | 0.9543 | 0.9928 | 1.14846668076582 |
| sens | HFrEFmeta | GCST90274768 | CCL25 | 17 | 200.413678774267 | 19.6788964893437 | empirical_F_min | 0.0226781807458172 | 26743 | 456520 | 0.1051 | 0.2135 | 0.6195 | 0.9086 | 0.9889 | 0.9992 | 1.12570903486608 |
| main | HFrEFmeta | GCST90274768 | CCL25 | 4 | 778.881661853397 | 61.9022234989946 | scenario_1% | 0.01 | 26743 | 456520 | 0.068 | 0.1178 | 0.324 | 0.5892 | 0.805 | 0.9259 | 1.19853882461236 |
| sens | HFrEFmeta | GCST90274768 | CCL25 | 17 | 200.413678774267 | 19.6788964893437 | scenario_1% | 0.01 | 26743 | 456520 | 0.068 | 0.1178 | 0.324 | 0.5892 | 0.805 | 0.9259 | 1.19853882461236 |
| main | HFrEFmeta | GCST90274768 | CCL25 | 4 | 778.881661853397 | 61.9022234989946 | scenario_2% | 0.02 | 26743 | 456520 | 0.0975 | 0.1934 | 0.566 | 0.871 | 0.9787 | 0.9979 | 1.13461769202034 |
| sens | HFrEFmeta | GCST90274768 | CCL25 | 17 | 200.413678774267 | 19.6788964893437 | scenario_2% | 0.02 | 26743 | 456520 | 0.0975 | 0.1934 | 0.566 | 0.871 | 0.9787 | 0.9979 | 1.13461769202034 |
| main | HFrEFmeta | GCST90274768 | CCL25 | 4 | 778.881661853397 | 61.9022234989946 | scenario_5% | 0.05 | 26743 | 456520 | 0.1814 | 0.4093 | 0.9196 | 0.9983 | 1 | 1 | 1.08245219126851 |
| sens | HFrEFmeta | GCST90274768 | CCL25 | 17 | 200.413678774267 | 19.6788964893437 | scenario_5% | 0.05 | 26743 | 456520 | 0.1814 | 0.4093 | 0.9196 | 0.9983 | 1 | 1 | 1.08245219126851 |
| sens | HFrEFmeta | GCST90274769 | CCL28 | 8 | 21.3064821038198 | 20.0138504155125 | empirical_F_mean | 0.0115534681691403 | 26743 | 456520 | 0.0728 | 0.1296 | 0.3654 | 0.6514 | 0.8578 | 0.9555 | 1.18276479206652 |
| sens | HFrEFmeta | GCST90274769 | CCL28 | 8 | 21.3064821038198 | 20.0138504155125 | empirical_F_min | 0.0108534878659696 | 26743 | 456520 | 0.0707 | 0.1243 | 0.3469 | 0.6243 | 0.8358 | 0.9439 | 1.18940529670082 |
| sens | HFrEFmeta | GCST90274769 | CCL28 | 8 | 21.3064821038198 | 20.0138504155125 | scenario_1% | 0.01 | 26743 | 456520 | 0.068 | 0.1178 | 0.324 | 0.5892 | 0.805 | 0.9259 | 1.19853882461236 |
| sens | HFrEFmeta | GCST90274769 | CCL28 | 8 | 21.3064821038198 | 20.0138504155125 | scenario_2% | 0.02 | 26743 | 456520 | 0.0975 | 0.1934 | 0.566 | 0.871 | 0.9787 | 0.9979 | 1.13461769202034 |
| sens | HFrEFmeta | GCST90274769 | CCL28 | 8 | 21.3064821038198 | 20.0138504155125 | scenario_5% | 0.05 | 26743 | 456520 | 0.1814 | 0.4093 | 0.9196 | 0.9983 | 1 | 1 | 1.08245219126851 |
| main | HFrEFmeta | GCST90274825 | CCL3 | 4 | 275.473087356253 | 29.7226886145405 | empirical_F_mean | 0.0734229102401891 | 26743 | 456520 | 0.2458 | 0.5546 | 0.9828 | 1 | 1 | 1 | 1.06744670780267 |
| sens | HFrEFmeta | GCST90274825 | CCL3 | 9 | 135.156502655912 | 20.1515797325377 | empirical_F_mean | 0.0818185053534551 | 26743 | 456520 | 0.2686 | 0.6003 | 0.9904 | 1 | 1 | 1 | 1.0637566724764 |
| main | HFrEFmeta | GCST90274825 | CCL3 | 4 | 275.473087356253 | 29.7226886145405 | empirical_F_min | 0.0080539891560122 | 26743 | 456520 | 0.0619 | 0.1029 | 0.2707 | 0.5005 | 0.7157 | 0.8635 | 1.2252983687477 |
| sens | HFrEFmeta | GCST90274825 | CCL3 | 9 | 135.156502655912 | 20.1515797325377 | empirical_F_min | 0.0122940858228443 | 26743 | 456520 | 0.075 | 0.1353 | 0.3847 | 0.6785 | 0.8783 | 0.9654 | 1.17642950146035 |
| main | HFrEFmeta | GCST90274825 | CCL3 | 4 | 275.473087356253 | 29.7226886145405 | scenario_1% | 0.01 | 26743 | 456520 | 0.068 | 0.1178 | 0.324 | 0.5892 | 0.805 | 0.9259 | 1.19853882461236 |
| sens | HFrEFmeta | GCST90274825 | CCL3 | 9 | 135.156502655912 | 20.1515797325377 | scenario_1% | 0.01 | 26743 | 456520 | 0.068 | 0.1178 | 0.324 | 0.5892 | 0.805 | 0.9259 | 1.19853882461236 |
| main | HFrEFmeta | GCST90274825 | CCL3 | 4 | 275.473087356253 | 29.7226886145405 | scenario_2% | 0.02 | 26743 | 456520 | 0.0975 | 0.1934 | 0.566 | 0.871 | 0.9787 | 0.9979 | 1.13461769202034 |
| sens | HFrEFmeta | GCST90274825 | CCL3 | 9 | 135.156502655912 | 20.1515797325377 | scenario_2% | 0.02 | 26743 | 456520 | 0.0975 | 0.1934 | 0.566 | 0.871 | 0.9787 | 0.9979 | 1.13461769202034 |
| main | HFrEFmeta | GCST90274825 | CCL3 | 4 | 275.473087356253 | 29.7226886145405 | scenario_5% | 0.05 | 26743 | 456520 | 0.1814 | 0.4093 | 0.9196 | 0.9983 | 1 | 1 | 1.08245219126851 |
| sens | HFrEFmeta | GCST90274825 | CCL3 | 9 | 135.156502655912 | 20.1515797325377 | scenario_5% | 0.05 | 26743 | 456520 | 0.1814 | 0.4093 | 0.9196 | 0.9983 | 1 | 1 | 1.08245219126851 |
| sens | HFrEFmeta | GCST90274770 | CCL4 | 11 | 71.0664022624415 | 19.7284027777778 | empirical_F_mean | 0.0528086819071068 | 26743 | 456520 | 0.1891 | 0.4281 | 0.9327 | 0.9989 | 1 | 1 | 1.08011909452345 |
| sens | HFrEFmeta | GCST90274770 | CCL4 | 11 | 71.0664022624415 | 19.7284027777778 | empirical_F_min | 0.0147109833254991 | 26743 | 456520 | 0.0822 | 0.1536 | 0.4457 | 0.7552 | 0.9279 | 0.9851 | 1.15949992333785 |
| sens | HFrEFmeta | GCST90274770 | CCL4 | 11 | 71.0664022624415 | 19.7284027777778 | scenario_1% | 0.01 | 26743 | 456520 | 0.068 | 0.1178 | 0.324 | 0.5892 | 0.805 | 0.9259 | 1.19853882461236 |
| sens | HFrEFmeta | GCST90274770 | CCL4 | 11 | 71.0664022624415 | 19.7284027777778 | scenario_2% | 0.02 | 26743 | 456520 | 0.0975 | 0.1934 | 0.566 | 0.871 | 0.9787 | 0.9979 | 1.13461769202034 |
| sens | HFrEFmeta | GCST90274770 | CCL4 | 11 | 71.0664022624415 | 19.7284027777778 | scenario_5% | 0.05 | 26743 | 456520 | 0.1814 | 0.4093 | 0.9196 | 0.9983 | 1 | 1 | 1.08245219126851 |
| main | HFrEFmeta | GCST90274823 | CCL7 | 3 | 36.9605752131616 | 31.0852969632658 | empirical_F_mean | 0.0075077541899311 | 26743 | 456520 | 0.0602 | 0.0986 | 0.2555 | 0.4735 | 0.6854 | 0.8391 | 1.23490040843871 |
| sens | HFrEFmeta | GCST90274823 | CCL7 | 10 | 26.3016367073693 | 19.8539960201768 | empirical_F_mean | 0.0178215877103033 | 26743 | 456520 | 0.0912 | 0.177 | 0.5188 | 0.831 | 0.9644 | 0.9952 | 1.14341167047399 |

| analysis | outcome | gcst | gene | n_iv | mean_F | min_F | R2_source | R2_used | case_n | ctrl_n | power_OR1.03 | power_OR1.05 | power_OR1.10 | power_OR1.15 | power_OR1.20 | power_OR1.25 | OR_at_80pct |
|---|---|---|---|---|---|---|---|---|---|---|---|---|---|---|---|---|---|
| main | HFrEFmeta | GCST90274823 | CCL7 | 3 | 36.9605752131616 | 31.0852969632658 | empirical_F_min | 0.0063168293763756 | 26743 | 456520 | 0.0563 | 0.0893 | 0.2221 | 0.4117 | 0.6105 | 0.7723 | 1.26073440070508 |
| sens | HFrEFmeta | GCST90274823 | CCL7 | 10 | 26.3016367073693 | 19.8539960201768 | empirical_F_min | 0.0134586446053039 | 26743 | 456520 | 0.0785 | 0.1441 | 0.4145 | 0.7176 | 0.9051 | 0.9768 | 1.1676485611803 |
| main | HFrEFmeta | GCST90274823 | CCL7 | 3 | 36.9605752131616 | 31.0852969632658 | scenario_1% | 0.01 | 26743 | 456520 | 0.068 | 0.1178 | 0.324 | 0.5892 | 0.805 | 0.9259 | 1.19853882461236 |
| sens | HFrEFmeta | GCST90274823 | CCL7 | 10 | 26.3016367073693 | 19.8539960201768 | scenario_1% | 0.01 | 26743 | 456520 | 0.068 | 0.1178 | 0.324 | 0.5892 | 0.805 | 0.9259 | 1.19853882461236 |
| main | HFrEFmeta | GCST90274823 | CCL7 | 3 | 36.9605752131616 | 31.0852969632658 | scenario_2% | 0.02 | 26743 | 456520 | 0.0975 | 0.1934 | 0.566 | 0.871 | 0.9787 | 0.9979 | 1.13461769202034 |
| sens | HFrEFmeta | GCST90274823 | CCL7 | 10 | 26.3016367073693 | 19.8539960201768 | scenario_2% | 0.02 | 26743 | 456520 | 0.0975 | 0.1934 | 0.566 | 0.871 | 0.9787 | 0.9979 | 1.13461769202034 |
| main | HFrEFmeta | GCST90274823 | CCL7 | 3 | 36.9605752131616 | 31.0852969632658 | scenario_5% | 0.05 | 26743 | 456520 | 0.1814 | 0.4093 | 0.9196 | 0.9983 | 1 | 1 | 1.08245219126851 |
| sens | HFrEFmeta | GCST90274823 | CCL7 | 10 | 26.3016367073693 | 19.8539960201768 | scenario_5% | 0.05 | 26743 | 456520 | 0.1814 | 0.4093 | 0.9196 | 0.9983 | 1 | 1 | 1.08245219126851 |
| sens | HFrEFmeta | GCST90274822 | CCL8 | 18 | 216.113351682873 | 19.662687893843 | empirical_F_mean | 0.260236207658525 | 26743 | 456520 | 0.6684 | 0.9767 | 1 | 1 | 1 | 1 | 1.03518326402616 |
| sens | HFrEFmeta | GCST90274822 | CCL8 | 18 | 216.113351682873 | 19.662687893843 | empirical_F_min | 0.0239924400101441 | 26743 | 456520 | 0.1088 | 0.2233 | 0.6439 | 0.9231 | 0.992 | 0.9995 | 1.12192781035629 |
| sens | HFrEFmeta | GCST90274822 | CCL8 | 18 | 216.113351682873 | 19.662687893843 | scenario_1% | 0.01 | 26743 | 456520 | 0.068 | 0.1178 | 0.324 | 0.5892 | 0.805 | 0.9259 | 1.19853882461236 |
| sens | HFrEFmeta | GCST90274822 | CCL8 | 18 | 216.113351682873 | 19.662687893843 | scenario_2% | 0.02 | 26743 | 456520 | 0.0975 | 0.1934 | 0.566 | 0.871 | 0.9787 | 0.9979 | 1.13461769202034 |
| sens | HFrEFmeta | GCST90274822 | CCL8 | 18 | 216.113351682873 | 19.662687893843 | scenario_5% | 0.05 | 26743 | 456520 | 0.1814 | 0.4093 | 0.9196 | 0.9983 | 1 | 1 | 1.08245219126851 |
| main | HFrEFmeta | GCST90274771 | CD244 | 3 | 129.245009817383 | 31.2179390274628 | empirical_F_mean | 0.0260903463468915 | 26743 | 456520 | 0.1148 | 0.2389 | 0.6803 | 0.9419 | 0.9953 | 0.9998 | 1.11652985692664 |
| sens | HFrEFmeta | GCST90274771 | CD244 | 12 | 48.6540500857266 | 19.5443555267199 | empirical_F_mean | 0.0395008636999614 | 26743 | 456520 | 0.1522 | 0.3366 | 0.8482 | 0.9915 | 0.9999 | 1 | 1.09337209818762 |
| main | HFrEFmeta | GCST90274771 | CD244 | 3 | 129.245009817383 | 31.2179390274628 | empirical_F_min | 0.0063437265147193 | 26743 | 456520 | 0.0564 | 0.0895 | 0.2228 | 0.4132 | 0.6123 | 0.774 | 1.26005780631636 |
| sens | HFrEFmeta | GCST90274771 | CD244 | 12 | 48.6540500857266 | 19.5443555267199 | empirical_F_min | 0.0158988279917126 | 26743 | 456520 | 0.0857 | 0.1625 | 0.4744 | 0.787 | 0.9447 | 0.9902 | 1.15275424508041 |
| main | HFrEFmeta | GCST90274771 | CD244 | 3 | 129.245009817383 | 31.2179390274628 | scenario_1% | 0.01 | 26743 | 456520 | 0.068 | 0.1178 | 0.324 | 0.5892 | 0.805 | 0.9259 | 1.19853882461236 |
| sens | HFrEFmeta | GCST90274771 | CD244 | 12 | 48.6540500857266 | 19.5443555267199 | scenario_1% | 0.01 | 26743 | 456520 | 0.068 | 0.1178 | 0.324 | 0.5892 | 0.805 | 0.9259 | 1.19853882461236 |
| main | HFrEFmeta | GCST90274771 | CD244 | 3 | 129.245009817383 | 31.2179390274628 | scenario_2% | 0.02 | 26743 | 456520 | 0.0975 | 0.1934 | 0.566 | 0.871 | 0.9787 | 0.9979 | 1.13461769202034 |
| sens | HFrEFmeta | GCST90274771 | CD244 | 12 | 48.6540500857266 | 19.5443555267199 | scenario_2% | 0.02 | 26743 | 456520 | 0.0975 | 0.1934 | 0.566 | 0.871 | 0.9787 | 0.9979 | 1.13461769202034 |
| main | HFrEFmeta | GCST90274771 | CD244 | 3 | 129.245009817383 | 31.2179390274628 | scenario_5% | 0.05 | 26743 | 456520 | 0.1814 | 0.4093 | 0.9196 | 0.9983 | 1 | 1 | 1.08245219126851 |
| sens | HFrEFmeta | GCST90274771 | CD244 | 12 | 48.6540500857266 | 19.5443555267199 | scenario_5% | 0.05 | 26743 | 456520 | 0.1814 | 0.4093 | 0.9196 | 0.9983 | 1 | 1 | 1.08245219126851 |
| sens | HFrEFmeta | GCST90274832 | CD274 | 17 | 28.2121148288008 | 19.7790858725762 | empirical_F_mean | 0.0324931612336234 | 26743 | 456520 | 0.1327 | 0.2861 | 0.7735 | 0.9762 | 0.9991 | 1 | 1.10358957767838 |
| sens | HFrEFmeta | GCST90274832 | CD274 | 17 | 28.2121148288008 | 19.7790858725762 | empirical_F_min | 0.0227934853061763 | 26743 | 456520 | 0.1054 | 0.2143 | 0.6217 | 0.9099 | 0.9892 | 0.9993 | 1.12536341937122 |
| sens | HFrEFmeta | GCST90274832 | CD274 | 17 | 28.2121148288008 | 19.7790858725762 | scenario_1% | 0.01 | 26743 | 456520 | 0.068 | 0.1178 | 0.324 | 0.5892 | 0.805 | 0.9259 | 1.19853882461236 |
| sens | HFrEFmeta | GCST90274832 | CD274 | 17 | 28.2121148288008 | 19.7790858725762 | scenario_2% | 0.02 | 26743 | 456520 | 0.0975 | 0.1934 | 0.566 | 0.871 | 0.9787 | 0.9979 | 1.13461769202034 |
| sens | HFrEFmeta | GCST90274832 | CD274 | 17 | 28.2121148288008 | 19.7790858725762 | scenario_5% | 0.05 | 26743 | 456520 | 0.1814 | 0.4093 | 0.9196 | 0.9983 | 1 | 1 | 1.08245219126851 |
| sens | HFrEFmeta | GCST90274772 | CD40LG | 8 | 181.00721093661 | 19.6230149388864 | empirical_F_mean | 0.097100314310244 | 26743 | 456520 | 0.3096 | 0.6744 | 0.9968 | 1 | 1 | 1 | 1.05834455765341 |
| sens | HFrEFmeta | GCST90274772 | CD40LG | 8 | 181.00721093661 | 19.6230149388864 | empirical_F_min | 0.0106418201815566 | 26743 | 456520 | 0.07 | 0.1227 | 0.3412 | 0.6158 | 0.8286 | 0.9398 | 1.19155587456313 |
| sens | HFrEFmeta | GCST90274772 | CD40LG | 8 | 181.00721093661 | 19.6230149388864 | scenario_1% | 0.01 | 26743 | 456520 | 0.068 | 0.1178 | 0.324 | 0.5892 | 0.805 | 0.9259 | 1.19853882461236 |
| sens | HFrEFmeta | GCST90274772 | CD40LG | 8 | 181.00721093661 | 19.6230149388864 | scenario_2% | 0.02 | 26743 | 456520 | 0.0975 | 0.1934 | 0.566 | 0.871 | 0.9787 | 0.9979 | 1.13461769202034 |
| sens | HFrEFmeta | GCST90274772 | CD40LG | 8 | 181.00721093661 | 19.6230149388864 | scenario_5% | 0.05 | 26743 | 456520 | 0.1814 | 0.4093 | 0.9196 | 0.9983 | 1 | 1 | 1.08245219126851 |
| sens | HFrEFmeta | GCST90274773 | CD5 | 8 | 31.544735215018 | 19.8276966892132 | empirical_F_mean | 0.0170933123613737 | 26743 | 456520 | 0.0891 | 0.1715 | 0.5023 | 0.8153 | 0.9579 | 0.9937 | 1.14674952742866 |
| sens | HFrEFmeta | GCST90274773 | CD5 | 8 | 31.544735215018 | 19.8276966892132 | empirical_F_min | 0.010752672602684 | 26743 | 456520 | 0.0704 | 0.1235 | 0.3442 | 0.6203 | 0.8324 | 0.942 | 1.19042077804153 |
| sens | HFrEFmeta | GCST90274773 | CD5 | 8 | 31.544735215018 | 19.8276966892132 | scenario_1% | 0.01 | 26743 | 456520 | 0.068 | 0.1178 | 0.324 | 0.5892 | 0.805 | 0.9259 | 1.19853882461236 |
| sens | HFrEFmeta | GCST90274773 | CD5 | 8 | 31.544735215018 | 19.8276966892132 | scenario_2% | 0.02 | 26743 | 456520 | 0.0975 | 0.1934 | 0.566 | 0.871 | 0.9787 | 0.9979 | 1.13461769202034 |
| sens | HFrEFmeta | GCST90274773 | CD5 | 8 | 31.544735215018 | 19.8276966892132 | scenario_5% | 0.05 | 26743 | 456520 | 0.1814 | 0.4093 | 0.9196 | 0.9983 | 1 | 1 | 1.08245219126851 |
| sens | HFrEFmeta | GCST90274774 | CD6 | 8 | 305.983646820265 | 20.4427642632771 | empirical_F_mean | 0.162779082093211 | 26743 | 456520 | 0.4738 | 0.8777 | 1 | 1 | 1 | 1 | 1.04471896809576 |
| sens | HFrEFmeta | GCST90274774 | CD6 | 8 | 305.983646820265 | 20.4427642632771 | empirical_F_min | 0.0110857650302081 | 26743 | 456520 | 0.0714 | 0.1261 | 0.3531 | 0.6335 | 0.8434 | 0.948 | 1.18712444319783 |
| sens | HFrEFmeta | GCST90274774 | CD6 | 8 | 305.983646820265 | 20.4427642632771 | scenario_1% | 0.01 | 26743 | 456520 | 0.068 | 0.1178 | 0.324 | 0.5892 | 0.805 | 0.9259 | 1.19853882461236 |
| sens | HFrEFmeta | GCST90274774 | CD6 | 8 | 305.983646820265 | 20.4427642632771 | scenario_2% | 0.02 | 26743 | 456520 | 0.0975 | 0.1934 | 0.566 | 0.871 | 0.9787 | 0.9979 | 1.13461769202034 |
| sens | HFrEFmeta | GCST90274774 | CD6 | 8 | 305.983646820265 | 20.4427642632771 | scenario_5% | 0.05 | 26743 | 456520 | 0.1814 | 0.4093 | 0.9196 | 0.9983 | 1 | 1 | 1.08245219126851 |
| main | HFrEFmeta | GCST90274775 | CDCP1 | 5 | 155.06966488374 | 49.4839476813318 | empirical_F_mean | 0.0520819974563312 | 26743 | 456520 | 0.1871 | 0.4232 | 0.9295 | 0.9988 | 1 | 1 | 1.08070394652772 |
| sens | HFrEFmeta | GCST90274775 | CDCP1 | 17 | 61.7619933778931 | 20.1307071814551 | empirical_F_mean | 0.0709727443157577 | 26743 | 456520 | 0.2391 | 0.5407 | 0.9797 | 0.9999 | 1 | 1 | 1.06864864888985 |
| main | HFrEFmeta | GCST90274775 | CDCP1 | 5 | 155.06966488374 | 49.4839476813318 | empirical_F_min | 0.0167384911611307 | 26743 | 456520 | 0.0881 | 0.1689 | 0.4941 | 0.8073 | 0.9543 | 0.9928 | 1.14846047813876 |
| sens | HFrEFmeta | GCST90274775 | CDCP1 | 17 | 61.7619933778931 | 20.1307071814551 | empirical_F_min | 0.0231981419414987 | 26743 | 456520 | 0.1066 | 0.2174 | 0.6293 | 0.9146 | 0.9902 | 0.9994 | 1.12417225003131 |
| main | HFrEFmeta | GCST90274775 | CDCP1 | 5 | 155.06966488374 | 49.4839476813318 | scenario_1% | 0.01 | 26743 | 456520 | 0.068 | 0.1178 | 0.324 | 0.5892 | 0.805 | 0.9259 | 1.19853882461236 |
| sens | HFrEFmeta | GCST90274775 | CDCP1 | 17 | 61.7619933778931 | 20.1307071814551 | scenario_1% | 0.01 | 26743 | 456520 | 0.068 | 0.1178 | 0.324 | 0.5892 | 0.805 | 0.9259 | 1.19853882461236 |
| main | HFrEFmeta | GCST90274775 | CDCP1 | 5 | 155.06966488374 | 49.4839476813318 | scenario_2% | 0.02 | 26743 | 456520 | 0.0975 | 0.1934 | 0.566 | 0.871 | 0.9787 | 0.9979 | 1.13461769202034 |
| sens | HFrEFmeta | GCST90274775 | CDCP1 | 17 | 61.7619933778931 | 20.1307071814551 | scenario_2% | 0.02 | 26743 | 456520 | 0.0975 | 0.1934 | 0.566 | 0.871 | 0.9787 | 0.9979 | 1.13461769202034 |
| main | HFrEFmeta | GCST90274775 | CDCP1 | 5 | 155.06966488374 | 49.4839476813318 | scenario_5% | 0.05 | 26743 | 456520 | 0.1814 | 0.4093 | 0.9196 | 0.9983 | 1 | 1 | 1.08245219126851 |
| sens | HFrEFmeta | GCST90274775 | CDCP1 | 17 | 61.7619933778931 | 20.1307071814551 | scenario_5% | 0.05 | 26743 | 456520 | 0.1814 | 0.4093 | 0.9196 | 0.9983 | 1 | 1 | 1.08245219126851 |
| sens | HFrEFmeta | GCST90274776 | CSF1 | 14 | 34.4548857054057 | 19.5915076592314 | empirical_F_mean | 0.0326665000915443 | 26743 | 456520 | 0.1332 | 0.2874 | 0.7757 | 0.9768 | 0.9992 | 1 | 1.10329583535083 |
| sens | HFrEFmeta | GCST90274776 | CSF1 | 14 | 34.4548857054057 | 19.5915076592314 | empirical_F_min | 0.0185933231059733 | 26743 | 456520 | 0.0935 | 0.1828 | 0.5359 | 0.8463 | 0.9703 | 0.9964 | 1.14010699460664 |
| sens | HFrEFmeta | GCST90274776 | CSF1 | 14 | 34.4548857054057 | 19.5915076592314 | scenario_1% | 0.01 | 26743 | 456520 | 0.068 | 0.1178 | 0.324 | 0.5892 | 0.805 | 0.9259 | 1.19853882461236 |
| sens | HFrEFmeta | GCST90274776 | CSF1 | 14 | 34.4548857054057 | 19.5915076592314 | scenario_2% | 0.02 | 26743 | 456520 | 0.0975 | 0.1934 | 0.566 | 0.871 | 0.9787 | 0.9979 | 1.13461769202034 |
| sens | HFrEFmeta | GCST90274776 | CSF1 | 14 | 34.4548857054057 | 19.5915076592314 | scenario_5% | 0.05 | 26743 | 456520 | 0.1814 | 0.4093 | 0.9196 | 0.9983 | 1 | 1 | 1.08245219126851 |
| main | HFrEFmeta | GCST90274777 | CST5 | 5 | 72.2269412408816 | 29.8674959437534 | empirical_F_mean | 0.0243940266275152 | 26743 | 456520 | 0.11 | 0.2263 | 0.6511 | 0.9271 | 0.9928 | 0.9996 | 1.12083756783167 |
| sens | HFrEFmeta | GCST90274777 | CST5 | 23 | 32.9520974486141 | 19.5588176949018 | empirical_F_mean | 0.0513308974059651 | 26743 | 456520 | 0.1851 | 0.4182 | 0.9261 | 0.9986 | 1 | 1 | 1.08132192680266 |
| main | HFrEFmeta | GCST90274777 | CST5 | 5 | 72.2269412408816 | 29.8674959437534 | empirical_F_min | 0.0101164354550535 | 26743 | 456520 | 0.0684 | 0.1187 | 0.3271 | 0.5941 | 0.8094 | 0.9286 | 1.19721698218782 |
| sens | HFrEFmeta | GCST90274777 | CST5 | 23 | 32.9520974486141 | 19.5588176949018 | empirical_F_min | 0.0304952725703219 | 26743 | 456520 | 0.1271 | 0.2715 | 0.7472 | 0.9684 | 0.9985 | 1 | 1.10716334940011 |

| analysis | outcome | gcst | gene | n_iv | mean_F | min_F | R2_source | R2_used | case_n | ctrl_n | power_OR1.03 | power_OR1.05 | power_OR1.10 | power_OR1.15 | power_OR1.20 | power_OR1.25 | OR_at_80pct |
|---|---|---|---|---|---|---|---|---|---|---|---|---|---|---|---|---|---|
| main | HFrEFmeta | GCST90274777 | CST5 | 5 | 72.2269412408816 | 29.8674959437534 | scenario_1% | 0.01 | 26743 | 456520 | 0.068 | 0.1178 | 0.324 | 0.5892 | 0.805 | 0.9259 | 1.19853882461236 |
| sens | HFrEFmeta | GCST90274777 | CST5 | 23 | 32.9520974486141 | 19.5588176949018 | scenario_1% | 0.01 | 26743 | 456520 | 0.068 | 0.1178 | 0.324 | 0.5892 | 0.805 | 0.9259 | 1.19853882461236 |
| main | HFrEFmeta | GCST90274777 | CST5 | 5 | 72.2269412408816 | 29.8674959437534 | scenario_2% | 0.02 | 26743 | 456520 | 0.0975 | 0.1934 | 0.566 | 0.871 | 0.9787 | 0.9979 | 1.13461769202034 |
| sens | HFrEFmeta | GCST90274777 | CST5 | 23 | 32.9520974486141 | 19.5588176949018 | scenario_2% | 0.02 | 26743 | 456520 | 0.0975 | 0.1934 | 0.566 | 0.871 | 0.9787 | 0.9979 | 1.13461769202034 |
| main | HFrEFmeta | GCST90274777 | CST5 | 5 | 72.2269412408816 | 29.8674959437534 | scenario_5% | 0.05 | 26743 | 456520 | 0.1814 | 0.4093 | 0.9196 | 0.9983 | 1 | 1 | 1.08245219126851 |
| sens | HFrEFmeta | GCST90274777 | CST5 | 23 | 32.9520974486141 | 19.5588176949018 | scenario_5% | 0.05 | 26743 | 456520 | 0.1814 | 0.4093 | 0.9196 | 0.9983 | 1 | 1 | 1.08245219126851 |
| main | HFrEFmeta | GCST90274778 | CX3CL1 | 3 | 38.7440487403356 | 31.3185322359396 | empirical_F_mean | 0.0078690786217312 | 26743 | 456520 | 0.0614 | 0.1014 | 0.2655 | 0.4915 | 0.7057 | 0.8556 | 1.22842065525474 |
| sens | HFrEFmeta | GCST90274778 | CX3CL1 | 16 | 26.4925434548713 | 19.6870388740778 | empirical_F_mean | 0.0287211376114374 | 26743 | 456520 | 0.1221 | 0.2584 | 0.7218 | 0.9595 | 0.9976 | 0.9999 | 1.11066198351564 |
| main | HFrEFmeta | GCST90274778 | CX3CL1 | 3 | 38.7440487403356 | 31.3185322359396 | empirical_F_min | 0.0063641244685377 | 26743 | 456520 | 0.0564 | 0.0897 | 0.2234 | 0.4143 | 0.6137 | 0.7753 | 1.25954806216847 |
| sens | HFrEFmeta | GCST90274778 | CX3CL1 | 16 | 26.4925434548713 | 19.6870388740778 | empirical_F_min | 0.0213529897397611 | 26743 | 456520 | 0.1013 | 0.2035 | 0.5937 | 0.8914 | 0.9847 | 0.9987 | 1.12989346670663 |
| main | HFrEFmeta | GCST90274778 | CX3CL1 | 3 | 38.7440487403356 | 31.3185322359396 | scenario_1% | 0.01 | 26743 | 456520 | 0.068 | 0.1178 | 0.324 | 0.5892 | 0.805 | 0.9259 | 1.19853882461236 |
| sens | HFrEFmeta | GCST90274778 | CX3CL1 | 16 | 26.4925434548713 | 19.6870388740778 | scenario_1% | 0.01 | 26743 | 456520 | 0.068 | 0.1178 | 0.324 | 0.5892 | 0.805 | 0.9259 | 1.19853882461236 |
| main | HFrEFmeta | GCST90274778 | CX3CL1 | 3 | 38.7440487403356 | 31.3185322359396 | scenario_2% | 0.02 | 26743 | 456520 | 0.0975 | 0.1934 | 0.566 | 0.871 | 0.9787 | 0.9979 | 1.13461769202034 |
| sens | HFrEFmeta | GCST90274778 | CX3CL1 | 16 | 26.4925434548713 | 19.6870388740778 | scenario_2% | 0.02 | 26743 | 456520 | 0.0975 | 0.1934 | 0.566 | 0.871 | 0.9787 | 0.9979 | 1.13461769202034 |
| main | HFrEFmeta | GCST90274778 | CX3CL1 | 3 | 38.7440487403356 | 31.3185322359396 | scenario_5% | 0.05 | 26743 | 456520 | 0.1814 | 0.4093 | 0.9196 | 0.9983 | 1 | 1 | 1.08245219126851 |
| sens | HFrEFmeta | GCST90274778 | CX3CL1 | 16 | 26.4925434548713 | 19.6870388740778 | scenario_5% | 0.05 | 26743 | 456520 | 0.1814 | 0.4093 | 0.9196 | 0.9983 | 1 | 1 | 1.08245219126851 |
| sens | HFrEFmeta | GCST90274779 | CXCL1 | 10 | 74.2515634905435 | 19.8594595051379 | empirical_F_mean | 0.0501487923342016 | 26743 | 456520 | 0.1818 | 0.4103 | 0.9204 | 0.9983 | 1 | 1 | 1.08232351912698 |
| sens | HFrEFmeta | GCST90274779 | CXCL1 | 10 | 74.2515634905435 | 19.8594595051379 | empirical_F_min | 0.0134623432114802 | 26743 | 456520 | 0.0785 | 0.1441 | 0.4146 | 0.7177 | 0.9052 | 0.9768 | 1.16762267579721 |
| sens | HFrEFmeta | GCST90274779 | CXCL1 | 10 | 74.2515634905435 | 19.8594595051379 | scenario_1% | 0.01 | 26743 | 456520 | 0.068 | 0.1178 | 0.324 | 0.5892 | 0.805 | 0.9259 | 1.19853882461236 |
| sens | HFrEFmeta | GCST90274779 | CXCL1 | 10 | 74.2515634905435 | 19.8594595051379 | scenario_2% | 0.02 | 26743 | 456520 | 0.0975 | 0.1934 | 0.566 | 0.871 | 0.9787 | 0.9979 | 1.13461769202034 |
| sens | HFrEFmeta | GCST90274779 | CXCL1 | 10 | 74.2515634905435 | 19.8594595051379 | scenario_5% | 0.05 | 26743 | 456520 | 0.1814 | 0.4093 | 0.9196 | 0.9983 | 1 | 1 | 1.08245219126851 |
| sens | HFrEFmeta | GCST90274780 | CXCL10 | 9 | 25.2022885043302 | 20.3226456815817 | empirical_F_mean | 0.0153701624538726 | 26743 | 456520 | 0.0841 | 0.1585 | 0.4617 | 0.7733 | 0.9377 | 0.9882 | 1.15565146271545 |
| sens | HFrEFmeta | GCST90274780 | CXCL10 | 9 | 25.2022885043302 | 20.3226456815817 | empirical_F_min | 0.0123983060516763 | 26743 | 456520 | 0.0753 | 0.1361 | 0.3874 | 0.6821 | 0.8809 | 0.9666 | 1.17558849330033 |
| sens | HFrEFmeta | GCST90274780 | CXCL10 | 9 | 25.2022885043302 | 20.3226456815817 | scenario_1% | 0.01 | 26743 | 456520 | 0.068 | 0.1178 | 0.324 | 0.5892 | 0.805 | 0.9259 | 1.19853882461236 |
| sens | HFrEFmeta | GCST90274780 | CXCL10 | 9 | 25.2022885043302 | 20.3226456815817 | scenario_2% | 0.02 | 26743 | 456520 | 0.0975 | 0.1934 | 0.566 | 0.871 | 0.9787 | 0.9979 | 1.13461769202034 |
| sens | HFrEFmeta | GCST90274780 | CXCL10 | 9 | 25.2022885043302 | 20.3226456815817 | scenario_5% | 0.05 | 26743 | 456520 | 0.1814 | 0.4093 | 0.9196 | 0.9983 | 1 | 1 | 1.08245219126851 |
| sens | HFrEFmeta | GCST90274781 | CXCL11 | 16 | 35.6122933278302 | 19.7368986831497 | empirical_F_mean | 0.0385842126626471 | 26743 | 456520 | 0.1497 | 0.3301 | 0.8398 | 0.9902 | 0.9998 | 1 | 1.09454134257632 |
| sens | HFrEFmeta | GCST90274781 | CXCL11 | 16 | 35.6122933278302 | 19.7368986831497 | empirical_F_min | 0.0214069964167125 | 26743 | 456520 | 0.1015 | 0.2039 | 0.5948 | 0.8922 | 0.9849 | 0.9988 | 1.1297148661303 |
| sens | HFrEFmeta | GCST90274781 | CXCL11 | 16 | 35.6122933278302 | 19.7368986831497 | scenario_1% | 0.01 | 26743 | 456520 | 0.068 | 0.1178 | 0.324 | 0.5892 | 0.805 | 0.9259 | 1.19853882461236 |
| sens | HFrEFmeta | GCST90274781 | CXCL11 | 16 | 35.6122933278302 | 19.7368986831497 | scenario_2% | 0.02 | 26743 | 456520 | 0.0975 | 0.1934 | 0.566 | 0.871 | 0.9787 | 0.9979 | 1.13461769202034 |
| sens | HFrEFmeta | GCST90274781 | CXCL11 | 16 | 35.6122933278302 | 19.7368986831497 | scenario_5% | 0.05 | 26743 | 456520 | 0.1814 | 0.4093 | 0.9196 | 0.9983 | 1 | 1 | 1.08245219126851 |
| main | HFrEFmeta | GCST90274782 | CXCL5 | 3 | 298.842813701909 | 52.655489809336 | empirical_F_mean | 0.0596459195414155 | 26743 | 456520 | 0.208 | 0.4722 | 0.9566 | 0.9996 | 1 | 1 | 1.07516834304959 |
| sens | HFrEFmeta | GCST90274782 | CXCL5 | 10 | 104.906917588719 | 19.6788964893437 | empirical_F_mean | 0.0707067302985873 | 26743 | 456520 | 0.2384 | 0.5391 | 0.9793 | 0.9999 | 1 | 1 | 1.06878300604109 |
| main | HFrEFmeta | GCST90274782 | CXCL5 | 3 | 298.842813701909 | 52.655489809336 | empirical_F_min | 0.0106844876796007 | 26743 | 456520 | 0.0701 | 0.123 | 0.3424 | 0.6176 | 0.8301 | 0.9407 | 1.19111664298401 |
| sens | HFrEFmeta | GCST90274782 | CXCL5 | 10 | 104.906917588719 | 19.6788964893437 | empirical_F_min | 0.013340106321069 | 26743 | 456520 | 0.0781 | 0.1432 | 0.4115 | 0.7138 | 0.9026 | 0.9758 | 1.16848440771566 |
| main | HFrEFmeta | GCST90274782 | CXCL5 | 3 | 298.842813701909 | 52.655489809336 | scenario_1% | 0.01 | 26743 | 456520 | 0.068 | 0.1178 | 0.324 | 0.5892 | 0.805 | 0.9259 | 1.19853882461236 |
| sens | HFrEFmeta | GCST90274782 | CXCL5 | 10 | 104.906917588719 | 19.6788964893437 | scenario_1% | 0.01 | 26743 | 456520 | 0.068 | 0.1178 | 0.324 | 0.5892 | 0.805 | 0.9259 | 1.19853882461236 |
| main | HFrEFmeta | GCST90274782 | CXCL5 | 3 | 298.842813701909 | 52.655489809336 | scenario_2% | 0.02 | 26743 | 456520 | 0.0975 | 0.1934 | 0.566 | 0.871 | 0.9787 | 0.9979 | 1.13461769202034 |
| sens | HFrEFmeta | GCST90274782 | CXCL5 | 10 | 104.906917588719 | 19.6788964893437 | scenario_2% | 0.02 | 26743 | 456520 | 0.0975 | 0.1934 | 0.566 | 0.871 | 0.9787 | 0.9979 | 1.13461769202034 |
| main | HFrEFmeta | GCST90274782 | CXCL5 | 3 | 298.842813701909 | 52.655489809336 | scenario_5% | 0.05 | 26743 | 456520 | 0.1814 | 0.4093 | 0.9196 | 0.9983 | 1 | 1 | 1.08245219126851 |
| sens | HFrEFmeta | GCST90274782 | CXCL5 | 10 | 104.906917588719 | 19.6788964893437 | scenario_5% | 0.05 | 26743 | 456520 | 0.1814 | 0.4093 | 0.9196 | 0.9983 | 1 | 1 | 1.08245219126851 |
| sens | HFrEFmeta | GCST90274783 | CXCL6 | 7 | 24.954107839007 | 19.5275116257295 | empirical_F_mean | 0.0118370466965306 | 26743 | 456520 | 0.0736 | 0.1318 | 0.3728 | 0.662 | 0.866 | 0.9596 | 1.18026150812544 |
| sens | HFrEFmeta | GCST90274783 | CXCL6 | 7 | 24.954107839007 | 19.5275116257295 | empirical_F_min | 0.009266334030315 | 26743 | 456520 | 0.0658 | 0.1122 | 0.304 | 0.5572 | 0.7746 | 0.9063 | 1.20750481962252 |
| sens | HFrEFmeta | GCST90274783 | CXCL6 | 7 | 24.954107839007 | 19.5275116257295 | scenario_1% | 0.01 | 26743 | 456520 | 0.068 | 0.1178 | 0.324 | 0.5892 | 0.805 | 0.9259 | 1.19853882461236 |
| sens | HFrEFmeta | GCST90274783 | CXCL6 | 7 | 24.954107839007 | 19.5275116257295 | scenario_2% | 0.02 | 26743 | 456520 | 0.0975 | 0.1934 | 0.566 | 0.871 | 0.9787 | 0.9979 | 1.13461769202034 |
| sens | HFrEFmeta | GCST90274783 | CXCL6 | 7 | 24.954107839007 | 19.5275116257295 | scenario_5% | 0.05 | 26743 | 456520 | 0.1814 | 0.4093 | 0.9196 | 0.9983 | 1 | 1 | 1.08245219126851 |
| sens | HFrEFmeta | GCST90274817 | CXCL8 | 15 | 25.1558662366469 | 19.6224093159788 | empirical_F_mean | 0.0255698318138 | 26743 | 456520 | 0.1133 | 0.235 | 0.6716 | 0.9377 | 0.9946 | 0.9998 | 1.11780328307294 |
| sens | HFrEFmeta | GCST90274817 | CXCL8 | 15 | 25.1558662366469 | 19.6224093159788 | empirical_F_min | 0.019952797839633 | 26743 | 456520 | 0.0973 | 0.193 | 0.565 | 0.8703 | 0.9785 | 0.9978 | 1.1347917354744 |
| sens | HFrEFmeta | GCST90274817 | CXCL8 | 15 | 25.1558662366469 | 19.6224093159788 | scenario_1% | 0.01 | 26743 | 456520 | 0.068 | 0.1178 | 0.324 | 0.5892 | 0.805 | 0.9259 | 1.19853882461236 |
| sens | HFrEFmeta | GCST90274817 | CXCL8 | 15 | 25.1558662366469 | 19.6224093159788 | scenario_2% | 0.02 | 26743 | 456520 | 0.0975 | 0.1934 | 0.566 | 0.871 | 0.9787 | 0.9979 | 1.13461769202034 |
| sens | HFrEFmeta | GCST90274817 | CXCL8 | 15 | 25.1558662366469 | 19.6224093159788 | scenario_5% | 0.05 | 26743 | 456520 | 0.1814 | 0.4093 | 0.9196 | 0.9983 | 1 | 1 | 1.08245219126851 |
| sens | HFrEFmeta | GCST90274784 | CXCL9 | 15 | 21.9591768100578 | 19.5374461678513 | empirical_F_mean | 0.0223253736982403 | 26743 | 456520 | 0.1041 | 0.2108 | 0.6128 | 0.9043 | 0.9879 | 0.9991 | 1.12678420506373 |
| sens | HFrEFmeta | GCST90274784 | CXCL9 | 15 | 21.9591768100578 | 19.5374461678513 | empirical_F_min | 0.0198665185637244 | 26743 | 456520 | 0.0971 | 0.1924 | 0.5632 | 0.8688 | 0.9781 | 0.9978 | 1.13511157935528 |
| sens | HFrEFmeta | GCST90274784 | CXCL9 | 15 | 21.9591768100578 | 19.5374461678513 | scenario_1% | 0.01 | 26743 | 456520 | 0.068 | 0.1178 | 0.324 | 0.5892 | 0.805 | 0.9259 | 1.19853882461236 |
| sens | HFrEFmeta | GCST90274784 | CXCL9 | 15 | 21.9591768100578 | 19.5374461678513 | scenario_2% | 0.02 | 26743 | 456520 | 0.0975 | 0.1934 | 0.566 | 0.871 | 0.9787 | 0.9979 | 1.13461769202034 |
| sens | HFrEFmeta | GCST90274784 | CXCL9 | 15 | 21.9591768100578 | 19.5374461678513 | scenario_5% | 0.05 | 26743 | 456520 | 0.1814 | 0.4093 | 0.9196 | 0.9983 | 1 | 1 | 1.08245219126851 |
| sens | HFrEFmeta | GCST90274785 | DNER | 9 | 22.19767556694 | 20.25 | empirical_F_mean | 0.0135404909501311 | 26743 | 456520 | 0.0787 | 0.1447 | 0.4166 | 0.7202 | 0.9068 | 0.9774 | 1.16707845975095 |
| sens | HFrEFmeta | GCST90274785 | DNER | 9 | 22.19767556694 | 20.25 | empirical_F_min | 0.0123540476876409 | 26743 | 456520 | 0.0752 | 0.1357 | 0.3863 | 0.6806 | 0.8798 | 0.9661 | 1.17594420524723 |
| sens | HFrEFmeta | GCST90274785 | DNER | 9 | 22.19767556694 | 20.25 | scenario_1% | 0.01 | 26743 | 456520 | 0.068 | 0.1178 | 0.324 | 0.5892 | 0.805 | 0.9259 | 1.19853882461236 |
| sens | HFrEFmeta | GCST90274785 | DNER | 9 | 22.19767556694 | 20.25 | scenario_2% | 0.02 | 26743 | 456520 | 0.0975 | 0.1934 | 0.566 | 0.871 | 0.9787 | 0.9979 | 1.13461769202034 |
| sens | HFrEFmeta | GCST90274785 | DNER | 9 | 22.19767556694 | 20.25 | scenario_5% | 0.05 | 26743 | 456520 | 0.1814 | 0.4093 | 0.9196 | 0.9983 | 1 | 1 | 1.08245219126851 |
| sens | HFrEFmeta | GCST90274758 | EIF4EBP1 | 6 | 41.9194469442624 | 19.6600213599146 | empirical_F_mean | 0.0170243707209055 | 26743 | 456520 | 0.0889 | 0.171 | 0.5007 | 0.8138 | 0.9572 | 0.9935 | 1.14707743935176 |

| analysis | outcome | gcst | gene | n_iv | mean_F | min_F | R2_source | R2_used | case_n | ctrl_n | power_OR1.03 | power_OR1.05 | power_OR1.10 | power_OR1.15 | power_OR1.20 | power_OR1.25 | OR_at_80pct |
|---|---|---|---|---|---|---|---|---|---|---|---|---|---|---|---|---|---|
| sens | HFrEFmeta | GCST90274758 | EIF4EBP1 | 6 | 41.9194469442624 | 19.6600213599146 | empirical_F_min | 0.0079963968793129 | 26743 | 456520 | 0.0618 | 0.1024 | 0.2691 | 0.4977 | 0.7126 | 0.8611 | 1.22625796829727 |
| sens | HFrEFmeta | GCST90274758 | EIF4EBP1 | 6 | 41.9194469442624 | 19.6600213599146 | scenario_1% | 0.01 | 26743 | 456520 | 0.068 | 0.1178 | 0.324 | 0.5892 | 0.805 | 0.9259 | 1.19853882461236 |
| sens | HFrEFmeta | GCST90274758 | EIF4EBP1 | 6 | 41.9194469442624 | 19.6600213599146 | scenario_2% | 0.02 | 26743 | 456520 | 0.0975 | 0.1934 | 0.566 | 0.871 | 0.9787 | 0.9979 | 1.13461769202034 |
| sens | HFrEFmeta | GCST90274758 | EIF4EBP1 | 6 | 41.9194469442624 | 19.6600213599146 | scenario_5% | 0.05 | 26743 | 456520 | 0.1814 | 0.4093 | 0.9196 | 0.9983 | 1 | 1 | 1.08245219126851 |
| sens | HFrEFmeta | GCST90274787 | FGF19 | 8 | 30.7206809463769 | 19.8767361111111 | empirical_F_mean | 0.0166477069425431 | 26743 | 456520 | 0.0878 | 0.1682 | 0.492 | 0.8052 | 0.9534 | 0.9926 | 1.14890771532935 |
| sens | HFrEFmeta | GCST90274787 | FGF19 | 8 | 30.7206809463769 | 19.8767361111111 | empirical_F_min | 0.010779231126548 | 26743 | 456520 | 0.0704 | 0.1237 | 0.3449 | 0.6214 | 0.8333 | 0.9425 | 1.1901517242285 |
| sens | HFrEFmeta | GCST90274787 | FGF19 | 8 | 30.7206809463769 | 19.8767361111111 | scenario_1% | 0.01 | 26743 | 456520 | 0.068 | 0.1178 | 0.324 | 0.5892 | 0.805 | 0.9259 | 1.19853882461236 |
| sens | HFrEFmeta | GCST90274787 | FGF19 | 8 | 30.7206809463769 | 19.8767361111111 | scenario_2% | 0.02 | 26743 | 456520 | 0.0975 | 0.1934 | 0.566 | 0.871 | 0.9787 | 0.9979 | 1.13461769202034 |
| sens | HFrEFmeta | GCST90274787 | FGF19 | 8 | 30.7206809463769 | 19.8767361111111 | scenario_5% | 0.05 | 26743 | 456520 | 0.1814 | 0.4093 | 0.9196 | 0.9983 | 1 | 1 | 1.08245219126851 |
| main | HFrEFmeta | GCST90274788 | FGF21 | 3 | 79.230514290957 | 30.5124716553288 | empirical_F_mean | 0.0160480618165742 | 26743 | 456520 | 0.0861 | 0.1637 | 0.4779 | 0.7907 | 0.9466 | 0.9908 | 1.15196411561364 |
| sens | HFrEFmeta | GCST90274788 | FGF21 | 9 | 40.6148637231968 | 19.5613260663934 | empirical_F_mean | 0.0247440129510453 | 26743 | 456520 | 0.111 | 0.2289 | 0.6573 | 0.9304 | 0.9934 | 0.9997 | 1.11991045211386 |
| main | HFrEFmeta | GCST90274788 | FGF21 | 3 | 79.230514290957 | 30.5124716553288 | empirical_F_min | 0.0062006663934572 | 26743 | 456520 | 0.0559 | 0.0884 | 0.2188 | 0.4055 | 0.6025 | 0.7647 | 1.26371588933998 |
| sens | HFrEFmeta | GCST90274788 | FGF21 | 9 | 40.6148637231968 | 19.5613260663934 | empirical_F_min | 0.0119344610855837 | 26743 | 456520 | 0.0739 | 0.1325 | 0.3754 | 0.6655 | 0.8687 | 0.9609 | 1.1794243968545 |
| main | HFrEFmeta | GCST90274788 | FGF21 | 3 | 79.230514290957 | 30.5124716553288 | scenario_1% | 0.01 | 26743 | 456520 | 0.068 | 0.1178 | 0.324 | 0.5892 | 0.805 | 0.9259 | 1.19853882461236 |
| sens | HFrEFmeta | GCST90274788 | FGF21 | 9 | 40.6148637231968 | 19.5613260663934 | scenario_1% | 0.01 | 26743 | 456520 | 0.068 | 0.1178 | 0.324 | 0.5892 | 0.805 | 0.9259 | 1.19853882461236 |
| main | HFrEFmeta | GCST90274788 | FGF21 | 3 | 79.230514290957 | 30.5124716553288 | scenario_2% | 0.02 | 26743 | 456520 | 0.0975 | 0.1934 | 0.566 | 0.871 | 0.9787 | 0.9979 | 1.13461769202034 |
| sens | HFrEFmeta | GCST90274788 | FGF21 | 9 | 40.6148637231968 | 19.5613260663934 | scenario_2% | 0.02 | 26743 | 456520 | 0.0975 | 0.1934 | 0.566 | 0.871 | 0.9787 | 0.9979 | 1.13461769202034 |
| main | HFrEFmeta | GCST90274788 | FGF21 | 3 | 79.230514290957 | 30.5124716553288 | scenario_5% | 0.05 | 26743 | 456520 | 0.1814 | 0.4093 | 0.9196 | 0.9983 | 1 | 1 | 1.08245219126851 |
| sens | HFrEFmeta | GCST90274788 | FGF21 | 9 | 40.6148637231968 | 19.5613260663934 | scenario_5% | 0.05 | 26743 | 456520 | 0.1814 | 0.4093 | 0.9196 | 0.9983 | 1 | 1 | 1.08245219126851 |
| sens | HFrEFmeta | GCST90274789 | FGF23 | 11 | 26.6937069441501 | 19.6020421436004 | empirical_F_mean | 0.0198954448283925 | 26743 | 456520 | 0.0972 | 0.1926 | 0.5638 | 0.8693 | 0.9782 | 0.9978 | 1.13500409919485 |
| sens | HFrEFmeta | GCST90274789 | FGF23 | 11 | 26.6937069441501 | 19.6020421436004 | empirical_F_min | 0.0146168845230231 | 26743 | 456520 | 0.0819 | 0.1529 | 0.4434 | 0.7525 | 0.9264 | 0.9845 | 1.16007232997742 |
| sens | HFrEFmeta | GCST90274789 | FGF23 | 11 | 26.6937069441501 | 19.6020421436004 | scenario_1% | 0.01 | 26743 | 456520 | 0.068 | 0.1178 | 0.324 | 0.5892 | 0.805 | 0.9259 | 1.19853882461236 |
| sens | HFrEFmeta | GCST90274789 | FGF23 | 11 | 26.6937069441501 | 19.6020421436004 | scenario_2% | 0.02 | 26743 | 456520 | 0.0975 | 0.1934 | 0.566 | 0.871 | 0.9787 | 0.9979 | 1.13461769202034 |
| sens | HFrEFmeta | GCST90274789 | FGF23 | 11 | 26.6937069441501 | 19.6020421436004 | scenario_5% | 0.05 | 26743 | 456520 | 0.1814 | 0.4093 | 0.9196 | 0.9983 | 1 | 1 | 1.08245219126851 |
| main | HFrEFmeta | GCST90274790 | FGF5 | 3 | 598.027828072021 | 33.1336513129144 | empirical_F_mean | 0.117030673677629 | 26743 | 456520 | 0.3617 | 0.7543 | 0.9993 | 1 | 1 | 1 | 1.05298385956717 |
| sens | HFrEFmeta | GCST90274790 | FGF5 | 15 | 137.040837207838 | 19.5350504049881 | empirical_F_mean | 0.13824782517065 | 26743 | 456520 | 0.4152 | 0.8208 | 0.9999 | 1 | 1 | 1 | 1.04863016134868 |
| main | HFrEFmeta | GCST90274790 | FGF5 | 3 | 598.027828072021 | 33.1336513129144 | empirical_F_min | 0.0067321404794669 | 26743 | 456520 | 0.0577 | 0.0926 | 0.2338 | 0.4337 | 0.638 | 0.7979 | 1.25082013664477 |
| sens | HFrEFmeta | GCST90274790 | FGF5 | 15 | 137.040837207838 | 19.5350504049881 | empirical_F_min | 0.0198640856747161 | 26743 | 456520 | 0.0971 | 0.1924 | 0.5632 | 0.8688 | 0.978 | 0.9978 | 1.1351206306063 |
| main | HFrEFmeta | GCST90274790 | FGF5 | 3 | 598.027828072021 | 33.1336513129144 | scenario_1% | 0.01 | 26743 | 456520 | 0.068 | 0.1178 | 0.324 | 0.5892 | 0.805 | 0.9259 | 1.19853882461236 |
| sens | HFrEFmeta | GCST90274790 | FGF5 | 15 | 137.040837207838 | 19.5350504049881 | scenario_1% | 0.01 | 26743 | 456520 | 0.068 | 0.1178 | 0.324 | 0.5892 | 0.805 | 0.9259 | 1.19853882461236 |
| main | HFrEFmeta | GCST90274790 | FGF5 | 3 | 598.027828072021 | 33.1336513129144 | scenario_2% | 0.02 | 26743 | 456520 | 0.0975 | 0.1934 | 0.566 | 0.871 | 0.9787 | 0.9979 | 1.13461769202034 |
| sens | HFrEFmeta | GCST90274790 | FGF5 | 15 | 137.040837207838 | 19.5350504049881 | scenario_2% | 0.02 | 26743 | 456520 | 0.0975 | 0.1934 | 0.566 | 0.871 | 0.9787 | 0.9979 | 1.13461769202034 |
| main | HFrEFmeta | GCST90274790 | FGF5 | 3 | 598.027828072021 | 33.1336513129144 | scenario_5% | 0.05 | 26743 | 456520 | 0.1814 | 0.4093 | 0.9196 | 0.9983 | 1 | 1 | 1.08245219126851 |
| sens | HFrEFmeta | GCST90274790 | FGF5 | 15 | 137.040837207838 | 19.5350504049881 | scenario_5% | 0.05 | 26743 | 456520 | 0.1814 | 0.4093 | 0.9196 | 0.9983 | 1 | 1 | 1.08245219126851 |
| main | HFrEFmeta | GCST90274791 | FLT3LG | 3 | 53.9002636506141 | 31.5861426596959 | empirical_F_mean | 0.010936147821135 | 26743 | 456520 | 0.0709 | 0.1249 | 0.3491 | 0.6276 | 0.8386 | 0.9454 | 1.18858435936751 |
| sens | HFrEFmeta | GCST90274791 | FLT3LG | 18 | 27.3157234666124 | 19.7488295184304 | empirical_F_mean | 0.0333134023020641 | 26743 | 456520 | 0.135 | 0.2921 | 0.7836 | 0.9788 | 0.9993 | 1 | 1.10222089930843 |
| main | HFrEFmeta | GCST90274791 | FLT3LG | 3 | 53.9002636506141 | 31.5861426596959 | empirical_F_min | 0.0064183882603753 | 26743 | 456520 | 0.0566 | 0.0901 | 0.2249 | 0.4172 | 0.6174 | 0.7788 | 1.2582059236789 |
| sens | HFrEFmeta | GCST90274791 | FLT3LG | 18 | 27.3157234666124 | 19.7488295184304 | empirical_F_min | 0.0240974094285302 | 26743 | 456520 | 0.1091 | 0.2241 | 0.6458 | 0.9241 | 0.9922 | 0.9996 | 1.12164004398756 |
| main | HFrEFmeta | GCST90274791 | FLT3LG | 3 | 53.9002636506141 | 31.5861426596959 | scenario_1% | 0.01 | 26743 | 456520 | 0.068 | 0.1178 | 0.324 | 0.5892 | 0.805 | 0.9259 | 1.19853882461236 |
| sens | HFrEFmeta | GCST90274791 | FLT3LG | 18 | 27.3157234666124 | 19.7488295184304 | scenario_1% | 0.01 | 26743 | 456520 | 0.068 | 0.1178 | 0.324 | 0.5892 | 0.805 | 0.9259 | 1.19853882461236 |
| main | HFrEFmeta | GCST90274791 | FLT3LG | 3 | 53.9002636506141 | 31.5861426596959 | scenario_2% | 0.02 | 26743 | 456520 | 0.0975 | 0.1934 | 0.566 | 0.871 | 0.9787 | 0.9979 | 1.13461769202034 |
| sens | HFrEFmeta | GCST90274791 | FLT3LG | 18 | 27.3157234666124 | 19.7488295184304 | scenario_2% | 0.02 | 26743 | 456520 | 0.0975 | 0.1934 | 0.566 | 0.871 | 0.9787 | 0.9979 | 1.13461769202034 |
| main | HFrEFmeta | GCST90274791 | FLT3LG | 3 | 53.9002636506141 | 31.5861426596959 | scenario_5% | 0.05 | 26743 | 456520 | 0.1814 | 0.4093 | 0.9196 | 0.9983 | 1 | 1 | 1.08245219126851 |
| sens | HFrEFmeta | GCST90274791 | FLT3LG | 18 | 27.3157234666124 | 19.7488295184304 | scenario_5% | 0.05 | 26743 | 456520 | 0.1814 | 0.4093 | 0.9196 | 0.9983 | 1 | 1 | 1.08245219126851 |
| sens | HFrEFmeta | GCST90274792 | GDNF | 7 | 32.4818477897067 | 19.7480476884631 | empirical_F_mean | 0.015399994180086 | 26743 | 456520 | 0.0842 | 0.1588 | 0.4624 | 0.7741 | 0.9381 | 0.9883 | 1.15548366856296 |
| sens | HFrEFmeta | GCST90274792 | GDNF | 7 | 32.4818477897067 | 19.7480476884631 | empirical_F_min | 0.0093708442804446 | 26743 | 456520 | 0.0661 | 0.113 | 0.3069 | 0.5618 | 0.7791 | 0.9094 | 1.20615523920652 |
| sens | HFrEFmeta | GCST90274792 | GDNF | 7 | 32.4818477897067 | 19.7480476884631 | scenario_1% | 0.01 | 26743 | 456520 | 0.068 | 0.1178 | 0.324 | 0.5892 | 0.805 | 0.9259 | 1.19853882461236 |
| sens | HFrEFmeta | GCST90274792 | GDNF | 7 | 32.4818477897067 | 19.7480476884631 | scenario_2% | 0.02 | 26743 | 456520 | 0.0975 | 0.1934 | 0.566 | 0.871 | 0.9787 | 0.9979 | 1.13461769202034 |
| sens | HFrEFmeta | GCST90274792 | GDNF | 7 | 32.4818477897067 | 19.7480476884631 | scenario_5% | 0.05 | 26743 | 456520 | 0.1814 | 0.4093 | 0.9196 | 0.9983 | 1 | 1 | 1.08245219126851 |
| sens | HFrEFmeta | GCST90274793 | HGF | 11 | 27.4905310957257 | 19.8051024246777 | empirical_F_mean | 0.0204882303637708 | 26743 | 456520 | 0.0989 | 0.1971 | 0.5762 | 0.8788 | 0.9811 | 0.9982 | 1.13285536754985 |
| sens | HFrEFmeta | GCST90274793 | HGF | 11 | 27.4905310957257 | 19.8051024246777 | empirical_F_min | 0.0147680995755324 | 26743 | 456520 | 0.0823 | 0.154 | 0.4471 | 0.7568 | 0.9288 | 0.9854 | 1.15915537903001 |
| sens | HFrEFmeta | GCST90274793 | HGF | 11 | 27.4905310957257 | 19.8051024246777 | scenario_1% | 0.01 | 26743 | 456520 | 0.068 | 0.1178 | 0.324 | 0.5892 | 0.805 | 0.9259 | 1.19853882461236 |
| sens | HFrEFmeta | GCST90274793 | HGF | 11 | 27.4905310957257 | 19.8051024246777 | scenario_2% | 0.02 | 26743 | 456520 | 0.0975 | 0.1934 | 0.566 | 0.871 | 0.9787 | 0.9979 | 1.13461769202034 |
| sens | HFrEFmeta | GCST90274793 | HGF | 11 | 27.4905310957257 | 19.8051024246777 | scenario_5% | 0.05 | 26743 | 456520 | 0.1814 | 0.4093 | 0.9196 | 0.9983 | 1 | 1 | 1.08245219126851 |
| sens | HFrEFmeta | GCST90274794 | IFNG | 8 | 21.5505516680608 | 19.5734063756028 | empirical_F_mean | 0.0116856218942493 | 26743 | 456520 | 0.0732 | 0.1306 | 0.3689 | 0.6564 | 0.8617 | 0.9575 | 1.18158566900444 |
| sens | HFrEFmeta | GCST90274794 | IFNG | 8 | 21.5505516680608 | 19.5734063756028 | empirical_F_min | 0.0106149524997209 | 26743 | 456520 | 0.0699 | 0.1225 | 0.3405 | 0.6148 | 0.8276 | 0.9393 | 1.19183397154414 |
| sens | HFrEFmeta | GCST90274794 | IFNG | 8 | 21.5505516680608 | 19.5734063756028 | scenario_1% | 0.01 | 26743 | 456520 | 0.068 | 0.1178 | 0.324 | 0.5892 | 0.805 | 0.9259 | 1.19853882461236 |
| sens | HFrEFmeta | GCST90274794 | IFNG | 8 | 21.5505516680608 | 19.5734063756028 | scenario_2% | 0.02 | 26743 | 456520 | 0.0975 | 0.1934 | 0.566 | 0.871 | 0.9787 | 0.9979 | 1.13461769202034 |
| sens | HFrEFmeta | GCST90274794 | IFNG | 8 | 21.5505516680608 | 19.5734063756028 | scenario_5% | 0.05 | 26743 | 456520 | 0.1814 | 0.4093 | 0.9196 | 0.9983 | 1 | 1 | 1.08245219126851 |
| sens | HFrEFmeta | GCST90274795 | IL10 | 11 | 23.6862406557295 | 19.9132613852785 | empirical_F_mean | 0.0176575079575185 | 26743 | 456520 | 0.0908 | 0.1758 | 0.5151 | 0.8275 | 0.9631 | 0.9949 | 1.14414422102037 |
| sens | HFrEFmeta | GCST90274795 | IL10 | 11 | 23.6862406557295 | 19.9132613852785 | empirical_F_min | 0.0148486417562825 | 26743 | 456520 | 0.0826 | 0.1546 | 0.4491 | 0.7591 | 0.93 | 0.9858 | 1.15867317374354 |
| sens | HFrEFmeta | GCST90274795 | IL10 | 11 | 23.6862406557295 | 19.9132613852785 | scenario_1% | 0.01 | 26743 | 456520 | 0.068 | 0.1178 | 0.324 | 0.5892 | 0.805 | 0.9259 | 1.19853882461236 |

| analysis | outcome | gcst | gene | n_iv | mean_F | min_F | R2_source | R2_used | case_n | ctrl_n | power_OR1.03 | power_OR1.05 | power_OR1.10 | power_OR1.15 | power_OR1.20 | power_OR1.25 | OR_at_80pct |
|---|---|---|---|---|---|---|---|---|---|---|---|---|---|---|---|---|---|
| sens | HFrEFmeta | GCST90274795 | IL10 | 11 | 23.6862406557295 | 19.9132613852785 | scenario_2% | 0.02 | 26743 | 456520 | 0.0975 | 0.1934 | 0.566 | 0.871 | 0.9787 | 0.9979 | 1.13461769202034 |
| sens | HFrEFmeta | GCST90274795 | IL10 | 11 | 23.6862406557295 | 19.9132613852785 | scenario_5% | 0.05 | 26743 | 456520 | 0.1814 | 0.4093 | 0.9196 | 0.9983 | 1 | 1 | 1.08245219126851 |
| sens | HFrEFmeta | GCST90274796 | IL10RA | 11 | 20.8817233272793 | 19.5275116257295 | empirical_F_mean | 0.0155697687345295 | 26743 | 456520 | 0.0847 | 0.16 | 0.4665 | 0.7786 | 0.9405 | 0.989 | 1.15453873126605 |
| sens | HFrEFmeta | GCST90274796 | IL10RA | 11 | 20.8817233272793 | 19.5275116257295 | empirical_F_min | 0.014561382047638 | 26743 | 456520 | 0.0817 | 0.1524 | 0.442 | 0.7509 | 0.9254 | 0.9842 | 1.16041277962375 |
| sens | HFrEFmeta | GCST90274796 | IL10RA | 11 | 20.8817233272793 | 19.5275116257295 | scenario_1% | 0.01 | 26743 | 456520 | 0.068 | 0.1178 | 0.324 | 0.5892 | 0.805 | 0.9259 | 1.19853882461236 |
| sens | HFrEFmeta | GCST90274796 | IL10RA | 11 | 20.8817233272793 | 19.5275116257295 | scenario_2% | 0.02 | 26743 | 456520 | 0.0975 | 0.1934 | 0.566 | 0.871 | 0.9787 | 0.9979 | 1.13461769202034 |
| sens | HFrEFmeta | GCST90274796 | IL10RA | 11 | 20.8817233272793 | 19.5275116257295 | scenario_5% | 0.05 | 26743 | 456520 | 0.1814 | 0.4093 | 0.9196 | 0.9983 | 1 | 1 | 1.08245219126851 |
| sens | HFrEFmeta | GCST90274797 | IL10RB | 11 | 152.96531754425 | 20.2833470507545 | empirical_F_mean | 0.113041478907816 | 26743 | 456520 | 0.3515 | 0.7398 | 0.999 | 1 | 1 | 1 | 1.05393961214246 |
| sens | HFrEFmeta | GCST90274797 | IL10RB | 11 | 152.96531754425 | 20.2833470507545 | empirical_F_min | 0.0151242226243509 | 26743 | 456520 | 0.0834 | 0.1567 | 0.4558 | 0.7667 | 0.9342 | 0.9871 | 1.15705531158773 |
| sens | HFrEFmeta | GCST90274797 | IL10RB | 11 | 152.96531754425 | 20.2833470507545 | scenario_1% | 0.01 | 26743 | 456520 | 0.068 | 0.1178 | 0.324 | 0.5892 | 0.805 | 0.9259 | 1.19853882461236 |
| sens | HFrEFmeta | GCST90274797 | IL10RB | 11 | 152.96531754425 | 20.2833470507545 | scenario_2% | 0.02 | 26743 | 456520 | 0.0975 | 0.1934 | 0.566 | 0.871 | 0.9787 | 0.9979 | 1.13461769202034 |
| sens | HFrEFmeta | GCST90274797 | IL10RB | 11 | 152.96531754425 | 20.2833470507545 | scenario_5% | 0.05 | 26743 | 456520 | 0.1814 | 0.4093 | 0.9196 | 0.9983 | 1 | 1 | 1.08245219126851 |
| main | HFrEFmeta | GCST90274798 | IL12B | 8 | 247.64236639246 | 31.6832529843894 | empirical_F_mean | 0.132255422571667 | 26743 | 456520 | 0.4003 | 0.8038 | 0.9998 | 1 | 1 | 1 | 1.04975078235607 |
| sens | HFrEFmeta | GCST90274798 | IL12B | 18 | 123.299190660618 | 19.7698298700884 | empirical_F_mean | 0.149400251277768 | 26743 | 456520 | 0.4423 | 0.849 | 0.9999 | 1 | 1 | 1 | 1.04673050151104 |
| main | HFrEFmeta | GCST90274798 | IL12B | 8 | 247.64236639246 | 31.6832529843894 | empirical_F_min | 0.0171682106376726 | 26743 | 456520 | 0.0893 | 0.1721 | 0.504 | 0.817 | 0.9586 | 0.9939 | 1.14639570206775 |
| sens | HFrEFmeta | GCST90274798 | IL12B | 18 | 123.299190660618 | 19.7698298700884 | empirical_F_min | 0.0241229995970406 | 26743 | 456520 | 0.1092 | 0.2243 | 0.6463 | 0.9244 | 0.9923 | 0.9996 | 1.12157019280818 |
| main | HFrEFmeta | GCST90274798 | IL12B | 8 | 247.64236639246 | 31.6832529843894 | scenario_1% | 0.01 | 26743 | 456520 | 0.068 | 0.1178 | 0.324 | 0.5892 | 0.805 | 0.9259 | 1.19853882461236 |
| sens | HFrEFmeta | GCST90274798 | IL12B | 18 | 123.299190660618 | 19.7698298700884 | scenario_1% | 0.01 | 26743 | 456520 | 0.068 | 0.1178 | 0.324 | 0.5892 | 0.805 | 0.9259 | 1.19853882461236 |
| main | HFrEFmeta | GCST90274798 | IL12B | 8 | 247.64236639246 | 31.6832529843894 | scenario_2% | 0.02 | 26743 | 456520 | 0.0975 | 0.1934 | 0.566 | 0.871 | 0.9787 | 0.9979 | 1.13461769202034 |
| sens | HFrEFmeta | GCST90274798 | IL12B | 18 | 123.299190660618 | 19.7698298700884 | scenario_2% | 0.02 | 26743 | 456520 | 0.0975 | 0.1934 | 0.566 | 0.871 | 0.9787 | 0.9979 | 1.13461769202034 |
| main | HFrEFmeta | GCST90274798 | IL12B | 8 | 247.64236639246 | 31.6832529843894 | scenario_5% | 0.05 | 26743 | 456520 | 0.1814 | 0.4093 | 0.9196 | 0.9983 | 1 | 1 | 1.08245219126851 |
| sens | HFrEFmeta | GCST90274798 | IL12B | 18 | 123.299190660618 | 19.7698298700884 | scenario_5% | 0.05 | 26743 | 456520 | 0.1814 | 0.4093 | 0.9196 | 0.9983 | 1 | 1 | 1.08245219126851 |
| sens | HFrEFmeta | GCST90274799 | IL13 | 14 | 22.3082683523839 | 19.7158340255528 | empirical_F_mean | 0.0211677668144757 | 26743 | 456520 | 0.1008 | 0.2022 | 0.59 | 0.8888 | 0.984 | 0.9986 | 1.13051153526897 |
| sens | HFrEFmeta | GCST90274799 | IL13 | 14 | 22.3082683523839 | 19.7158340255528 | empirical_F_min | 0.0187111573638832 | 26743 | 456520 | 0.0938 | 0.1837 | 0.5385 | 0.8485 | 0.9711 | 0.9965 | 1.13962182252377 |
| sens | HFrEFmeta | GCST90274799 | IL13 | 14 | 22.3082683523839 | 19.7158340255528 | scenario_1% | 0.01 | 26743 | 456520 | 0.068 | 0.1178 | 0.324 | 0.5892 | 0.805 | 0.9259 | 1.19853882461236 |
| sens | HFrEFmeta | GCST90274799 | IL13 | 14 | 22.3082683523839 | 19.7158340255528 | scenario_2% | 0.02 | 26743 | 456520 | 0.0975 | 0.1934 | 0.566 | 0.871 | 0.9787 | 0.9979 | 1.13461769202034 |
| sens | HFrEFmeta | GCST90274799 | IL13 | 14 | 22.3082683523839 | 19.7158340255528 | scenario_5% | 0.05 | 26743 | 456520 | 0.1814 | 0.4093 | 0.9196 | 0.9983 | 1 | 1 | 1.08245219126851 |
| sens | HFrEFmeta | GCST90274800 | IL15RA | 9 | 113.300591464324 | 20.1390413046792 | empirical_F_mean | 0.068688762271693 | 26743 | 456520 | 0.2328 | 0.5274 | 0.9763 | 0.9999 | 1 | 1 | 1.06982830363729 |
| sens | HFrEFmeta | GCST90274800 | IL15RA | 9 | 113.300591464324 | 20.1390413046792 | empirical_F_min | 0.0122864468152466 | 26743 | 456520 | 0.075 | 0.1352 | 0.3845 | 0.6782 | 0.8781 | 0.9653 | 1.17649160810906 |
| sens | HFrEFmeta | GCST90274800 | IL15RA | 9 | 113.300591464324 | 20.1390413046792 | scenario_1% | 0.01 | 26743 | 456520 | 0.068 | 0.1178 | 0.324 | 0.5892 | 0.805 | 0.9259 | 1.19853882461236 |
| sens | HFrEFmeta | GCST90274800 | IL15RA | 9 | 113.300591464324 | 20.1390413046792 | scenario_2% | 0.02 | 26743 | 456520 | 0.0975 | 0.1934 | 0.566 | 0.871 | 0.9787 | 0.9979 | 1.13461769202034 |
| sens | HFrEFmeta | GCST90274800 | IL15RA | 9 | 113.300591464324 | 20.1390413046792 | scenario_5% | 0.05 | 26743 | 456520 | 0.1814 | 0.4093 | 0.9196 | 0.9983 | 1 | 1 | 1.08245219126851 |
| sens | HFrEFmeta | GCST90274801 | IL17A | 9 | 22.4735485823832 | 19.8605860113422 | empirical_F_mean | 0.0137085160358624 | 26743 | 456520 | 0.0792 | 0.146 | 0.4208 | 0.7254 | 0.9101 | 0.9787 | 1.16592561637894 |
| sens | HFrEFmeta | GCST90274801 | IL17A | 9 | 22.4735485823832 | 19.8605860113422 | empirical_F_min | 0.0121167952381259 | 26743 | 456520 | 0.0745 | 0.1339 | 0.3801 | 0.6721 | 0.8736 | 0.9632 | 1.17788756640036 |
| sens | HFrEFmeta | GCST90274801 | IL17A | 9 | 22.4735485823832 | 19.8605860113422 | scenario_1% | 0.01 | 26743 | 456520 | 0.068 | 0.1178 | 0.324 | 0.5892 | 0.805 | 0.9259 | 1.19853882461236 |
| sens | HFrEFmeta | GCST90274801 | IL17A | 9 | 22.4735485823832 | 19.8605860113422 | scenario_2% | 0.02 | 26743 | 456520 | 0.0975 | 0.1934 | 0.566 | 0.871 | 0.9787 | 0.9979 | 1.13461769202034 |
| sens | HFrEFmeta | GCST90274801 | IL17A | 9 | 22.4735485823832 | 19.8605860113422 | scenario_5% | 0.05 | 26743 | 456520 | 0.1814 | 0.4093 | 0.9196 | 0.9983 | 1 | 1 | 1.08245219126851 |
| sens | HFrEFmeta | GCST90274802 | IL17C | 16 | 23.7400279582841 | 19.7291215006127 | empirical_F_mean | 0.0257418771686711 | 26743 | 456520 | 0.1138 | 0.2363 | 0.6745 | 0.9391 | 0.9948 | 0.9998 | 1.11737785573937 |
| sens | HFrEFmeta | GCST90274802 | IL17C | 16 | 23.7400279582841 | 19.7291215006127 | empirical_F_min | 0.0213985724256366 | 26743 | 456520 | 0.1015 | 0.2039 | 0.5946 | 0.8921 | 0.9848 | 0.9988 | 1.12974267684057 |
| sens | HFrEFmeta | GCST90274802 | IL17C | 16 | 23.7400279582841 | 19.7291215006127 | scenario_1% | 0.01 | 26743 | 456520 | 0.068 | 0.1178 | 0.324 | 0.5892 | 0.805 | 0.9259 | 1.19853882461236 |
| sens | HFrEFmeta | GCST90274802 | IL17C | 16 | 23.7400279582841 | 19.7291215006127 | scenario_2% | 0.02 | 26743 | 456520 | 0.0975 | 0.1934 | 0.566 | 0.871 | 0.9787 | 0.9979 | 1.13461769202034 |
| sens | HFrEFmeta | GCST90274802 | IL17C | 16 | 23.7400279582841 | 19.7291215006127 | scenario_5% | 0.05 | 26743 | 456520 | 0.1814 | 0.4093 | 0.9196 | 0.9983 | 1 | 1 | 1.08245219126851 |
| sens | HFrEFmeta | GCST90274803 | IL18 | 9 | 23.4320294620091 | 19.69140625 | empirical_F_mean | 0.014292246051285 | 26743 | 456520 | 0.081 | 0.1504 | 0.4354 | 0.7431 | 0.9209 | 0.9827 | 1.16209447641205 |
| sens | HFrEFmeta | GCST90274803 | IL18 | 9 | 23.4320294620091 | 19.69140625 | empirical_F_min | 0.0120137177066295 | 26743 | 456520 | 0.0742 | 0.1331 | 0.3775 | 0.6684 | 0.8709 | 0.9619 | 1.17875162661202 |
| sens | HFrEFmeta | GCST90274803 | IL18 | 9 | 23.4320294620091 | 19.69140625 | scenario_1% | 0.01 | 26743 | 456520 | 0.068 | 0.1178 | 0.324 | 0.5892 | 0.805 | 0.9259 | 1.19853882461236 |
| sens | HFrEFmeta | GCST90274803 | IL18 | 9 | 23.4320294620091 | 19.69140625 | scenario_2% | 0.02 | 26743 | 456520 | 0.0975 | 0.1934 | 0.566 | 0.871 | 0.9787 | 0.9979 | 1.13461769202034 |
| sens | HFrEFmeta | GCST90274803 | IL18 | 9 | 23.4320294620091 | 19.69140625 | scenario_5% | 0.05 | 26743 | 456520 | 0.1814 | 0.4093 | 0.9196 | 0.9983 | 1 | 1 | 1.08245219126851 |
| sens | HFrEFmeta | GCST90274804 | IL18R1 | 14 | 181.774031458346 | 19.7258501783591 | empirical_F_mean | 0.170636650055774 | 26743 | 456520 | 0.4918 | 0.8921 | 1 | 1 | 1 | 1 | 1.04365141097324 |
| sens | HFrEFmeta | GCST90274804 | IL18R1 | 14 | 181.774031458346 | 19.7258501783591 | empirical_F_min | 0.0187206504040128 | 26743 | 456520 | 0.0938 | 0.1838 | 0.5387 | 0.8487 | 0.9712 | 0.9965 | 1.13958295010145 |
| sens | HFrEFmeta | GCST90274804 | IL18R1 | 14 | 181.774031458346 | 19.7258501783591 | scenario_1% | 0.01 | 26743 | 456520 | 0.068 | 0.1178 | 0.324 | 0.5892 | 0.805 | 0.9259 | 1.19853882461236 |
| sens | HFrEFmeta | GCST90274804 | IL18R1 | 14 | 181.774031458346 | 19.7258501783591 | scenario_2% | 0.02 | 26743 | 456520 | 0.0975 | 0.1934 | 0.566 | 0.871 | 0.9787 | 0.9979 | 1.13461769202034 |
| sens | HFrEFmeta | GCST90274804 | IL18R1 | 14 | 181.774031458346 | 19.7258501783591 | scenario_5% | 0.05 | 26743 | 456520 | 0.1814 | 0.4093 | 0.9196 | 0.9983 | 1 | 1 | 1.08245219126851 |
| sens | HFrEFmeta | GCST90274805 | IL1A | 13 | 32.1739368709855 | 19.6122448979592 | empirical_F_mean | 0.0283294670674582 | 26743 | 456520 | 0.121 | 0.2555 | 0.7159 | 0.9572 | 0.9973 | 0.9999 | 1.1114806164854 |
| sens | HFrEFmeta | GCST90274805 | IL1A | 13 | 32.1739368709855 | 19.6122448979592 | empirical_F_min | 0.0172834792184597 | 26743 | 456520 | 0.0897 | 0.173 | 0.5066 | 0.8195 | 0.9597 | 0.9941 | 1.14585601960314 |
| sens | HFrEFmeta | GCST90274805 | IL1A | 13 | 32.1739368709855 | 19.6122448979592 | scenario_1% | 0.01 | 26743 | 456520 | 0.068 | 0.1178 | 0.324 | 0.5892 | 0.805 | 0.9259 | 1.19853882461236 |
| sens | HFrEFmeta | GCST90274805 | IL1A | 13 | 32.1739368709855 | 19.6122448979592 | scenario_2% | 0.02 | 26743 | 456520 | 0.0975 | 0.1934 | 0.566 | 0.871 | 0.9787 | 0.9979 | 1.13461769202034 |
| sens | HFrEFmeta | GCST90274805 | IL1A | 13 | 32.1739368709855 | 19.6122448979592 | scenario_5% | 0.05 | 26743 | 456520 | 0.1814 | 0.4093 | 0.9196 | 0.9983 | 1 | 1 | 1.08245219126851 |
| sens | HFrEFmeta | GCST90274806 | IL2 | 9 | 22.047323088007 | 19.7470828983472 | empirical_F_mean | 0.01344891360634 | 26743 | 456520 | 0.0785 | 0.144 | 0.4143 | 0.7172 | 0.9049 | 0.9767 | 1.16771672120571 |
| sens | HFrEFmeta | GCST90274806 | IL2 | 9 | 22.047323088007 | 19.7470828983472 | empirical_F_min | 0.0120476405327718 | 26743 | 456520 | 0.0743 | 0.1334 | 0.3783 | 0.6697 | 0.8718 | 0.9623 | 1.1784659136817 |
| sens | HFrEFmeta | GCST90274806 | IL2 | 9 | 22.047323088007 | 19.7470828983472 | scenario_1% | 0.01 | 26743 | 456520 | 0.068 | 0.1178 | 0.324 | 0.5892 | 0.805 | 0.9259 | 1.19853882461236 |
| sens | HFrEFmeta | GCST90274806 | IL2 | 9 | 22.047323088007 | 19.7470828983472 | scenario_2% | 0.02 | 26743 | 456520 | 0.0975 | 0.1934 | 0.566 | 0.871 | 0.9787 | 0.9979 | 1.13461769202034 |
| sens | HFrEFmeta | GCST90274806 | IL2 | 9 | 22.047323088007 | 19.7470828983472 | scenario_5% | 0.05 | 26743 | 456520 | 0.1814 | 0.4093 | 0.9196 | 0.9983 | 1 | 1 | 1.08245219126851 |

| analysis | outcome | gcst | gene | n_iv | mean_F | min_F | R2_source | R2_used | case_n | ctrl_n | power_OR1.03 | power_OR1.05 | power_OR1.10 | power_OR1.15 | power_OR1.20 | power_OR1.25 | OR_at_80pct |
|---|---|---|---|---|---|---|---|---|---|---|---|---|---|---|---|---|---|
| sens | HFrEFmeta | GCST90274807 | IL20 | 5 | 20.6503073892775 | 20.105098855359 | empirical_F_mean | 0.0069988466339957 | 26743 | 456520 | 0.0585 | 0.0947 | 0.2412 | 0.4476 | 0.6549 | 0.813 | 1.24500005290731 |
| sens | HFrEFmeta | GCST90274807 | IL20 | 5 | 20.6503073892775 | 20.105098855359 | empirical_F_min | 0.0068143152182799 | 26743 | 456520 | 0.0579 | 0.0932 | 0.2361 | 0.438 | 0.6433 | 0.8026 | 1.24898452813496 |
| sens | HFrEFmeta | GCST90274807 | IL20 | 5 | 20.6503073892775 | 20.105098855359 | scenario_1% | 0.01 | 26743 | 456520 | 0.068 | 0.1178 | 0.324 | 0.5892 | 0.805 | 0.9259 | 1.19853882461236 |
| sens | HFrEFmeta | GCST90274807 | IL20 | 5 | 20.6503073892775 | 20.105098855359 | scenario_2% | 0.02 | 26743 | 456520 | 0.0975 | 0.1934 | 0.566 | 0.871 | 0.9787 | 0.9979 | 1.13461769202034 |
| sens | HFrEFmeta | GCST90274807 | IL20 | 5 | 20.6503073892775 | 20.105098855359 | scenario_5% | 0.05 | 26743 | 456520 | 0.1814 | 0.4093 | 0.9196 | 0.9983 | 1 | 1 | 1.08245219126851 |
| sens | HFrEFmeta | GCST90274808 | IL20RA | 6 | 23.0062336551511 | 19.7858852292488 | empirical_F_mean | 0.0093552926881218 | 26743 | 456520 | 0.066 | 0.1129 | 0.3065 | 0.5611 | 0.7785 | 0.9089 | 1.20635441954691 |
| sens | HFrEFmeta | GCST90274808 | IL20RA | 6 | 23.0062336551511 | 19.7858852292488 | empirical_F_min | 0.0080475213170197 | 26743 | 456520 | 0.0619 | 0.1028 | 0.2705 | 0.5002 | 0.7154 | 0.8632 | 1.22540547986125 |
| sens | HFrEFmeta | GCST90274808 | IL20RA | 6 | 23.0062336551511 | 19.7858852292488 | scenario_1% | 0.01 | 26743 | 456520 | 0.068 | 0.1178 | 0.324 | 0.5892 | 0.805 | 0.9259 | 1.19853882461236 |
| sens | HFrEFmeta | GCST90274808 | IL20RA | 6 | 23.0062336551511 | 19.7858852292488 | scenario_2% | 0.02 | 26743 | 456520 | 0.0975 | 0.1934 | 0.566 | 0.871 | 0.9787 | 0.9979 | 1.13461769202034 |
| sens | HFrEFmeta | GCST90274808 | IL20RA | 6 | 23.0062336551511 | 19.7858852292488 | scenario_5% | 0.05 | 26743 | 456520 | 0.1814 | 0.4093 | 0.9196 | 0.9983 | 1 | 1 | 1.08245219126851 |
| sens | HFrEFmeta | GCST90274809 | IL22RA1 | 9 | 21.3950289761688 | 19.9019935903478 | empirical_F_mean | 0.013051589848122 | 26743 | 456520 | 0.0773 | 0.141 | 0.4042 | 0.7043 | 0.8964 | 0.9733 | 1.17057076867131 |
| sens | HFrEFmeta | GCST90274809 | IL22RA1 | 9 | 21.3950289761688 | 19.9019935903478 | empirical_F_min | 0.0121420236109863 | 26743 | 456520 | 0.0746 | 0.1341 | 0.3808 | 0.673 | 0.8743 | 0.9635 | 1.17767793686854 |
| sens | HFrEFmeta | GCST90274809 | IL22RA1 | 9 | 21.3950289761688 | 19.9019935903478 | scenario_1% | 0.01 | 26743 | 456520 | 0.068 | 0.1178 | 0.324 | 0.5892 | 0.805 | 0.9259 | 1.19853882461236 |
| sens | HFrEFmeta | GCST90274809 | IL22RA1 | 9 | 21.3950289761688 | 19.9019935903478 | scenario_2% | 0.02 | 26743 | 456520 | 0.0975 | 0.1934 | 0.566 | 0.871 | 0.9787 | 0.9979 | 1.13461769202034 |
| sens | HFrEFmeta | GCST90274809 | IL22RA1 | 9 | 21.3950289761688 | 19.9019935903478 | scenario_5% | 0.05 | 26743 | 456520 | 0.1814 | 0.4093 | 0.9196 | 0.9983 | 1 | 1 | 1.08245219126851 |
| sens | HFrEFmeta | GCST90274810 | IL24 | 7 | 21.7805551000204 | 19.8286851211073 | empirical_F_mean | 0.0103338859576192 | 26743 | 456520 | 0.0691 | 0.1204 | 0.333 | 0.6032 | 0.8176 | 0.9335 | 1.19481546732137 |
| sens | HFrEFmeta | GCST90274810 | IL24 | 7 | 21.7805551000204 | 19.8286851211073 | empirical_F_min | 0.0094090569251083 | 26743 | 456520 | 0.0662 | 0.1133 | 0.3079 | 0.5635 | 0.7808 | 0.9104 | 1.20566818613065 |
| sens | HFrEFmeta | GCST90274810 | IL24 | 7 | 21.7805551000204 | 19.8286851211073 | scenario_1% | 0.01 | 26743 | 456520 | 0.068 | 0.1178 | 0.324 | 0.5892 | 0.805 | 0.9259 | 1.19853882461236 |
| sens | HFrEFmeta | GCST90274810 | IL24 | 7 | 21.7805551000204 | 19.8286851211073 | scenario_2% | 0.02 | 26743 | 456520 | 0.0975 | 0.1934 | 0.566 | 0.871 | 0.9787 | 0.9979 | 1.13461769202034 |
| sens | HFrEFmeta | GCST90274810 | IL24 | 7 | 21.7805551000204 | 19.8286851211073 | scenario_5% | 0.05 | 26743 | 456520 | 0.1814 | 0.4093 | 0.9196 | 0.9983 | 1 | 1 | 1.08245219126851 |
| sens | HFrEFmeta | GCST90274811 | IL2RB | 5 | 21.7568268556597 | 19.8185876034257 | empirical_F_mean | 0.0073733175593814 | 26743 | 456520 | 0.0598 | 0.0976 | 0.2517 | 0.4668 | 0.6775 | 0.8325 | 1.23745075462121 |
| sens | HFrEFmeta | GCST90274811 | IL2RB | 5 | 21.7568268556597 | 19.8185876034257 | empirical_F_min | 0.0067173370814362 | 26743 | 456520 | 0.0576 | 0.0925 | 0.2333 | 0.433 | 0.6371 | 0.797 | 1.25115498642139 |
| sens | HFrEFmeta | GCST90274811 | IL2RB | 5 | 21.7568268556597 | 19.8185876034257 | scenario_1% | 0.01 | 26743 | 456520 | 0.068 | 0.1178 | 0.324 | 0.5892 | 0.805 | 0.9259 | 1.19853882461236 |
| sens | HFrEFmeta | GCST90274811 | IL2RB | 5 | 21.7568268556597 | 19.8185876034257 | scenario_2% | 0.02 | 26743 | 456520 | 0.0975 | 0.1934 | 0.566 | 0.871 | 0.9787 | 0.9979 | 1.13461769202034 |
| sens | HFrEFmeta | GCST90274811 | IL2RB | 5 | 21.7568268556597 | 19.8185876034257 | scenario_5% | 0.05 | 26743 | 456520 | 0.1814 | 0.4093 | 0.9196 | 0.9983 | 1 | 1 | 1.08245219126851 |
| sens | HFrEFmeta | GCST90274812 | IL33 | 10 | 20.9104785183906 | 19.5175861348492 | empirical_F_mean | 0.0141737988235191 | 26743 | 456520 | 0.0806 | 0.1495 | 0.4325 | 0.7396 | 0.9188 | 0.9819 | 1.16285073006573 |
| sens | HFrEFmeta | GCST90274812 | IL33 | 10 | 20.9104785183906 | 19.5175861348492 | empirical_F_min | 0.0132309004960914 | 26743 | 456520 | 0.0778 | 0.1424 | 0.4088 | 0.7102 | 0.9003 | 0.9749 | 1.16926531685373 |
| sens | HFrEFmeta | GCST90274812 | IL33 | 10 | 20.9104785183906 | 19.5175861348492 | scenario_1% | 0.01 | 26743 | 456520 | 0.068 | 0.1178 | 0.324 | 0.5892 | 0.805 | 0.9259 | 1.19853882461236 |
| sens | HFrEFmeta | GCST90274812 | IL33 | 10 | 20.9104785183906 | 19.5175861348492 | scenario_2% | 0.02 | 26743 | 456520 | 0.0975 | 0.1934 | 0.566 | 0.871 | 0.9787 | 0.9979 | 1.13461769202034 |
| sens | HFrEFmeta | GCST90274812 | IL33 | 10 | 20.9104785183906 | 19.5175861348492 | scenario_5% | 0.05 | 26743 | 456520 | 0.1814 | 0.4093 | 0.9196 | 0.9983 | 1 | 1 | 1.08245219126851 |
| sens | HFrEFmeta | GCST90274813 | IL4 | 9 | 21.5391862366495 | 19.5722240025637 | empirical_F_mean | 0.013139401582414 | 26743 | 456520 | 0.0775 | 0.1417 | 0.4065 | 0.7072 | 0.8983 | 0.9741 | 1.16992780667705 |
| sens | HFrEFmeta | GCST90274813 | IL4 | 9 | 21.5391862366495 | 19.5722240025637 | empirical_F_min | 0.0119411011482868 | 26743 | 456520 | 0.074 | 0.1326 | 0.3756 | 0.6658 | 0.8689 | 0.961 | 1.17936774890034 |
| sens | HFrEFmeta | GCST90274813 | IL4 | 9 | 21.5391862366495 | 19.5722240025637 | scenario_1% | 0.01 | 26743 | 456520 | 0.068 | 0.1178 | 0.324 | 0.5892 | 0.805 | 0.9259 | 1.19853882461236 |
| sens | HFrEFmeta | GCST90274813 | IL4 | 9 | 21.5391862366495 | 19.5722240025637 | scenario_2% | 0.02 | 26743 | 456520 | 0.0975 | 0.1934 | 0.566 | 0.871 | 0.9787 | 0.9979 | 1.13461769202034 |
| sens | HFrEFmeta | GCST90274813 | IL4 | 9 | 21.5391862366495 | 19.5722240025637 | scenario_5% | 0.05 | 26743 | 456520 | 0.1814 | 0.4093 | 0.9196 | 0.9983 | 1 | 1 | 1.08245219126851 |
| sens | HFrEFmeta | GCST90274814 | IL5 | 8 | 21.2972722717898 | 19.5758501112779 | empirical_F_mean | 0.011548481334714 | 26743 | 456520 | 0.0728 | 0.1296 | 0.3653 | 0.6513 | 0.8577 | 0.9555 | 1.18280972466561 |
| sens | HFrEFmeta | GCST90274814 | IL5 | 8 | 21.2972722717898 | 19.5758501112779 | empirical_F_min | 0.0106162760156259 | 26743 | 456520 | 0.0699 | 0.1225 | 0.3405 | 0.6148 | 0.8277 | 0.9393 | 1.19182024479699 |
| sens | HFrEFmeta | GCST90274814 | IL5 | 8 | 21.2972722717898 | 19.5758501112779 | scenario_1% | 0.01 | 26743 | 456520 | 0.068 | 0.1178 | 0.324 | 0.5892 | 0.805 | 0.9259 | 1.19853882461236 |
| sens | HFrEFmeta | GCST90274814 | IL5 | 8 | 21.2972722717898 | 19.5758501112779 | scenario_2% | 0.02 | 26743 | 456520 | 0.0975 | 0.1934 | 0.566 | 0.871 | 0.9787 | 0.9979 | 1.13461769202034 |
| sens | HFrEFmeta | GCST90274814 | IL5 | 8 | 21.2972722717898 | 19.5758501112779 | scenario_5% | 0.05 | 26743 | 456520 | 0.1814 | 0.4093 | 0.9196 | 0.9983 | 1 | 1 | 1.08245219126851 |
| sens | HFrEFmeta | GCST90274815 | IL6 | 7 | 47.73514368855 | 20.5424149888722 | empirical_F_mean | 0.0226083892959707 | 26743 | 456520 | 0.1049 | 0.2129 | 0.6182 | 0.9077 | 0.9887 | 0.9992 | 1.12591959496913 |
| sens | HFrEFmeta | GCST90274815 | IL6 | 7 | 47.73514368855 | 20.5424149888722 | empirical_F_min | 0.0097472625990219 | 26743 | 456520 | 0.0673 | 0.1159 | 0.3171 | 0.5784 | 0.7949 | 0.9196 | 1.20149845682914 |
| sens | HFrEFmeta | GCST90274815 | IL6 | 7 | 47.73514368855 | 20.5424149888722 | scenario_1% | 0.01 | 26743 | 456520 | 0.068 | 0.1178 | 0.324 | 0.5892 | 0.805 | 0.9259 | 1.19853882461236 |
| sens | HFrEFmeta | GCST90274815 | IL6 | 7 | 47.73514368855 | 20.5424149888722 | scenario_2% | 0.02 | 26743 | 456520 | 0.0975 | 0.1934 | 0.566 | 0.871 | 0.9787 | 0.9979 | 1.13461769202034 |
| sens | HFrEFmeta | GCST90274815 | IL6 | 7 | 47.73514368855 | 20.5424149888722 | scenario_5% | 0.05 | 26743 | 456520 | 0.1814 | 0.4093 | 0.9196 | 0.9983 | 1 | 1 | 1.08245219126851 |
| sens | HFrEFmeta | GCST90274816 | IL7 | 12 | 21.7606996104146 | 19.6410123966942 | empirical_F_mean | 0.0176991074100768 | 26743 | 456520 | 0.0909 | 0.1761 | 0.516 | 0.8284 | 0.9634 | 0.9949 | 1.1439574571534 |
| sens | HFrEFmeta | GCST90274816 | IL7 | 12 | 21.7606996104146 | 19.6410123966942 | empirical_F_min | 0.0159773511680676 | 26743 | 456520 | 0.0859 | 0.1631 | 0.4762 | 0.789 | 0.9457 | 0.9905 | 1.15233729809919 |
| sens | HFrEFmeta | GCST90274816 | IL7 | 12 | 21.7606996104146 | 19.6410123966942 | scenario_1% | 0.01 | 26743 | 456520 | 0.068 | 0.1178 | 0.324 | 0.5892 | 0.805 | 0.9259 | 1.19853882461236 |
| sens | HFrEFmeta | GCST90274816 | IL7 | 12 | 21.7606996104146 | 19.6410123966942 | scenario_2% | 0.02 | 26743 | 456520 | 0.0975 | 0.1934 | 0.566 | 0.871 | 0.9787 | 0.9979 | 1.13461769202034 |
| sens | HFrEFmeta | GCST90274816 | IL7 | 12 | 21.7606996104146 | 19.6410123966942 | scenario_5% | 0.05 | 26743 | 456520 | 0.1814 | 0.4093 | 0.9196 | 0.9983 | 1 | 1 | 1.08245219126851 |
| main | HFrEFmeta | GCST90274833 | KITLG | 8 | 101.172954729819 | 33.5829750067186 | empirical_F_mean | 0.0545657790351906 | 26743 | 456520 | 0.194 | 0.4396 | 0.9398 | 0.9992 | 1 | 1 | 1.07875524172308 |
| sens | HFrEFmeta | GCST90274833 | KITLG | 31 | 42.0391627187883 | 19.8321777777778 | empirical_F_mean | 0.0882097326214623 | 26743 | 456520 | 0.2859 | 0.6327 | 0.9939 | 1 | 1 | 1 | 1.06131797672503 |
| main | HFrEFmeta | GCST90274833 | KITLG | 8 | 101.172954729819 | 33.5829750067186 | empirical_F_min | 0.0181952721073396 | 26743 | 456520 | 0.0923 | 0.1798 | 0.5271 | 0.8385 | 0.9674 | 0.9958 | 1.14178327283383 |
| sens | HFrEFmeta | GCST90274833 | KITLG | 31 | 42.0391627187883 | 19.8321777777778 | empirical_F_min | 0.0416760103898989 | 26743 | 456520 | 0.1583 | 0.352 | 0.8665 | 0.9939 | 0.9999 | 1 | 1.09076017887059 |
| main | HFrEFmeta | GCST90274833 | KITLG | 8 | 101.172954729819 | 33.5829750067186 | scenario_1% | 0.01 | 26743 | 456520 | 0.068 | 0.1178 | 0.324 | 0.5892 | 0.805 | 0.9259 | 1.19853882461236 |
| sens | HFrEFmeta | GCST90274833 | KITLG | 31 | 42.0391627187883 | 19.8321777777778 | scenario_1% | 0.01 | 26743 | 456520 | 0.068 | 0.1178 | 0.324 | 0.5892 | 0.805 | 0.9259 | 1.19853882461236 |
| main | HFrEFmeta | GCST90274833 | KITLG | 8 | 101.172954729819 | 33.5829750067186 | scenario_2% | 0.02 | 26743 | 456520 | 0.0975 | 0.1934 | 0.566 | 0.871 | 0.9787 | 0.9979 | 1.13461769202034 |
| sens | HFrEFmeta | GCST90274833 | KITLG | 31 | 42.0391627187883 | 19.8321777777778 | scenario_2% | 0.02 | 26743 | 456520 | 0.0975 | 0.1934 | 0.566 | 0.871 | 0.9787 | 0.9979 | 1.13461769202034 |
| main | HFrEFmeta | GCST90274833 | KITLG | 8 | 101.172954729819 | 33.5829750067186 | scenario_5% | 0.05 | 26743 | 456520 | 0.1814 | 0.4093 | 0.9196 | 0.9983 | 1 | 1 | 1.08245219126851 |
| sens | HFrEFmeta | GCST90274833 | KITLG | 31 | 42.0391627187883 | 19.8321777777778 | scenario_5% | 0.05 | 26743 | 456520 | 0.1814 | 0.4093 | 0.9196 | 0.9983 | 1 | 1 | 1.08245219126851 |
| sens | HFrEFmeta | GCST90274819 | LIF | 11 | 21.1144994356634 | 19.5636094674556 | empirical_F_mean | 0.0157430821675777 | 26743 | 456520 | 0.0852 | 0.1614 | 0.4707 | 0.783 | 0.9427 | 0.9897 | 1.1535912680784 |
| sens | HFrEFmeta | GCST90274819 | LIF | 11 | 21.1144994356634 | 19.5636094674556 | empirical_F_min | 0.0145882639860562 | 26743 | 456520 | 0.0818 | 0.1526 | 0.4427 | 0.7517 | 0.9259 | 0.9844 | 1.16024762296324 |

| analysis | outcome | gcst | gene | n_iv | mean_F | min_F | R2_source | R2_used | case_n | ctrl_n | power_OR1.03 | power_OR1.05 | power_OR1.10 | power_OR1.15 | power_OR1.20 | power_OR1.25 | OR_at_80pct |
|---|---|---|---|---|---|---|---|---|---|---|---|---|---|---|---|---|---|
| sens | HFrEFmeta | GCST90274819 | LIF | 11 | 21.1144994356634 | 19.5636094674556 | scenario_1% | 0.01 | 26743 | 456520 | 0.068 | 0.1178 | 0.324 | 0.5892 | 0.805 | 0.9259 | 1.19853882461236 |
| sens | HFrEFmeta | GCST90274819 | LIF | 11 | 21.1144994356634 | 19.5636094674556 | scenario_2% | 0.02 | 26743 | 456520 | 0.0975 | 0.1934 | 0.566 | 0.871 | 0.9787 | 0.9979 | 1.13461769202034 |
| sens | HFrEFmeta | GCST90274819 | LIF | 11 | 21.1144994356634 | 19.5636094674556 | scenario_5% | 0.05 | 26743 | 456520 | 0.1814 | 0.4093 | 0.9196 | 0.9983 | 1 | 1 | 1.08245219126851 |
| sens | HFrEFmeta | GCST90274820 | LIFR | 13 | 46.8564985259006 | 19.571776 | empirical_F_mean | 0.0412166178687414 | 26743 | 456520 | 0.157 | 0.3488 | 0.8628 | 0.9934 | 0.9999 | 1 | 1.09129381427893 |
| sens | HFrEFmeta | GCST90274820 | LIFR | 13 | 46.8564985259006 | 19.571776 | empirical_F_min | 0.0172478629303725 | 26743 | 456520 | 0.0896 | 0.1727 | 0.5058 | 0.8187 | 0.9594 | 0.994 | 1.14602215011831 |
| sens | HFrEFmeta | GCST90274820 | LIFR | 13 | 46.8564985259006 | 19.571776 | scenario_1% | 0.01 | 26743 | 456520 | 0.068 | 0.1178 | 0.324 | 0.5892 | 0.805 | 0.9259 | 1.19853882461236 |
| sens | HFrEFmeta | GCST90274820 | LIFR | 13 | 46.8564985259006 | 19.571776 | scenario_2% | 0.02 | 26743 | 456520 | 0.0975 | 0.1934 | 0.566 | 0.871 | 0.9787 | 0.9979 | 1.13461769202034 |
| sens | HFrEFmeta | GCST90274820 | LIFR | 13 | 46.8564985259006 | 19.571776 | scenario_5% | 0.05 | 26743 | 456520 | 0.1814 | 0.4093 | 0.9196 | 0.9983 | 1 | 1 | 1.08245219126851 |
| sens | HFrEFmeta | GCST90274840 | LTA | 10 | 314.928968030996 | 19.69140625 | empirical_F_mean | 0.209297836588516 | 26743 | 456520 | 0.5746 | 0.9432 | 1 | 1 | 1 | 1 | 1.03932034669359 |
| sens | HFrEFmeta | GCST90274840 | LTA | 10 | 314.928968030996 | 19.69140625 | empirical_F_min | 0.0133485752295883 | 26743 | 456520 | 0.0782 | 0.1433 | 0.4118 | 0.714 | 0.9028 | 0.9759 | 1.16842428694478 |
| sens | HFrEFmeta | GCST90274840 | LTA | 10 | 314.928968030996 | 19.69140625 | scenario_1% | 0.01 | 26743 | 456520 | 0.068 | 0.1178 | 0.324 | 0.5892 | 0.805 | 0.9259 | 1.19853882461236 |
| sens | HFrEFmeta | GCST90274840 | LTA | 10 | 314.928968030996 | 19.69140625 | scenario_2% | 0.02 | 26743 | 456520 | 0.0975 | 0.1934 | 0.566 | 0.871 | 0.9787 | 0.9979 | 1.13461769202034 |
| sens | HFrEFmeta | GCST90274840 | LTA | 10 | 314.928968030996 | 19.69140625 | scenario_5% | 0.05 | 26743 | 456520 | 0.1814 | 0.4093 | 0.9196 | 0.9983 | 1 | 1 | 1.08245219126851 |
| main | HFrEFmeta | GCST90274826 | MMP1 | 4 | 42.4474991945637 | 31.2179390274628 | empirical_F_mean | 0.0114921384902895 | 26743 | 456520 | 0.0726 | 0.1292 | 0.3638 | 0.6491 | 0.856 | 0.9546 | 1.18331963589816 |
| sens | HFrEFmeta | GCST90274826 | MMP1 | 13 | 28.0129359778016 | 19.8795296511957 | empirical_F_mean | 0.0246726184652423 | 26743 | 456520 | 0.1108 | 0.2284 | 0.656 | 0.9297 | 0.9933 | 0.9997 | 1.12009787648862 |
| main | HFrEFmeta | GCST90274826 | MMP1 | 4 | 42.4474991945637 | 31.2179390274628 | empirical_F_min | 0.0084583020196257 | 26743 | 456520 | 0.0632 | 0.106 | 0.2818 | 0.5199 | 0.7366 | 0.8794 | 1.21888232180158 |
| sens | HFrEFmeta | GCST90274826 | MMP1 | 13 | 28.0129359778016 | 19.8795296511957 | empirical_F_min | 0.017518709053046 | 26743 | 456520 | 0.0904 | 0.1747 | 0.5119 | 0.8246 | 0.9618 | 0.9946 | 1.14477255262719 |
| main | HFrEFmeta | GCST90274826 | MMP1 | 4 | 42.4474991945637 | 31.2179390274628 | scenario_1% | 0.01 | 26743 | 456520 | 0.068 | 0.1178 | 0.324 | 0.5892 | 0.805 | 0.9259 | 1.19853882461236 |
| sens | HFrEFmeta | GCST90274826 | MMP1 | 13 | 28.0129359778016 | 19.8795296511957 | scenario_1% | 0.01 | 26743 | 456520 | 0.068 | 0.1178 | 0.324 | 0.5892 | 0.805 | 0.9259 | 1.19853882461236 |
| main | HFrEFmeta | GCST90274826 | MMP1 | 4 | 42.4474991945637 | 31.2179390274628 | scenario_2% | 0.02 | 26743 | 456520 | 0.0975 | 0.1934 | 0.566 | 0.871 | 0.9787 | 0.9979 | 1.13461769202034 |
| sens | HFrEFmeta | GCST90274826 | MMP1 | 13 | 28.0129359778016 | 19.8795296511957 | scenario_2% | 0.02 | 26743 | 456520 | 0.0975 | 0.1934 | 0.566 | 0.871 | 0.9787 | 0.9979 | 1.13461769202034 |
| main | HFrEFmeta | GCST90274826 | MMP1 | 4 | 42.4474991945637 | 31.2179390274628 | scenario_5% | 0.05 | 26743 | 456520 | 0.1814 | 0.4093 | 0.9196 | 0.9983 | 1 | 1 | 1.08245219126851 |
| sens | HFrEFmeta | GCST90274826 | MMP1 | 13 | 28.0129359778016 | 19.8795296511957 | scenario_5% | 0.05 | 26743 | 456520 | 0.1814 | 0.4093 | 0.9196 | 0.9983 | 1 | 1 | 1.08245219126851 |
| sens | HFrEFmeta | GCST90274827 | MMP10 | 7 | 21.3462086930015 | 19.6410123966942 | empirical_F_mean | 0.0101281064469948 | 26743 | 456520 | 0.0684 | 0.1188 | 0.3274 | 0.5946 | 0.8099 | 0.9289 | 1.19708589417266 |
| sens | HFrEFmeta | GCST90274827 | MMP10 | 7 | 21.3462086930015 | 19.6410123966942 | empirical_F_min | 0.0093201215147061 | 26743 | 456520 | 0.0659 | 0.1126 | 0.3055 | 0.5596 | 0.7769 | 0.9079 | 1.20680695235381 |
| sens | HFrEFmeta | GCST90274827 | MMP10 | 7 | 21.3462086930015 | 19.6410123966942 | scenario_1% | 0.01 | 26743 | 456520 | 0.068 | 0.1178 | 0.324 | 0.5892 | 0.805 | 0.9259 | 1.19853882461236 |
| sens | HFrEFmeta | GCST90274827 | MMP10 | 7 | 21.3462086930015 | 19.6410123966942 | scenario_2% | 0.02 | 26743 | 456520 | 0.0975 | 0.1934 | 0.566 | 0.871 | 0.9787 | 0.9979 | 1.13461769202034 |
| sens | HFrEFmeta | GCST90274827 | MMP10 | 7 | 21.3462086930015 | 19.6410123966942 | scenario_5% | 0.05 | 26743 | 456520 | 0.1814 | 0.4093 | 0.9196 | 0.9983 | 1 | 1 | 1.08245219126851 |
| sens | HFrEFmeta | GCST90274762 | NGF | 13 | 22.4331659717643 | 20.3156507917619 | empirical_F_mean | 0.0197656632655687 | 26743 | 456520 | 0.0968 | 0.1916 | 0.5611 | 0.8672 | 0.9775 | 0.9977 | 1.13548829863566 |
| sens | HFrEFmeta | GCST90274762 | NGF | 13 | 22.4331659717643 | 20.3156507917619 | empirical_F_min | 0.0179025087684272 | 26743 | 456520 | 0.0915 | 0.1776 | 0.5206 | 0.8326 | 0.9651 | 0.9953 | 1.14305439137681 |
| sens | HFrEFmeta | GCST90274762 | NGF | 13 | 22.4331659717643 | 20.3156507917619 | scenario_1% | 0.01 | 26743 | 456520 | 0.068 | 0.1178 | 0.324 | 0.5892 | 0.805 | 0.9259 | 1.19853882461236 |
| sens | HFrEFmeta | GCST90274762 | NGF | 13 | 22.4331659717643 | 20.3156507917619 | scenario_2% | 0.02 | 26743 | 456520 | 0.0975 | 0.1934 | 0.566 | 0.871 | 0.9787 | 0.9979 | 1.13461769202034 |
| sens | HFrEFmeta | GCST90274762 | NGF | 13 | 22.4331659717643 | 20.3156507917619 | scenario_5% | 0.05 | 26743 | 456520 | 0.1814 | 0.4093 | 0.9196 | 0.9983 | 1 | 1 | 1.08245219126851 |
| sens | HFrEFmeta | GCST90274828 | NRTN | 4 | 21.9616246945877 | 19.7825796391178 | empirical_F_mean | 0.0059540956532865 | 26743 | 456520 | 0.0551 | 0.0865 | 0.2119 | 0.3922 | 0.5853 | 0.7478 | 1.2703845097121 |
| sens | HFrEFmeta | GCST90274828 | NRTN | 4 | 21.9616246945877 | 19.7825796391178 | empirical_F_min | 0.0053641190906439 | 26743 | 456520 | 0.053 | 0.0818 | 0.1952 | 0.3596 | 0.5417 | 0.7033 | 1.28854029448835 |
| sens | HFrEFmeta | GCST90274828 | NRTN | 4 | 21.9616246945877 | 19.7825796391178 | scenario_1% | 0.01 | 26743 | 456520 | 0.068 | 0.1178 | 0.324 | 0.5892 | 0.805 | 0.9259 | 1.19853882461236 |
| sens | HFrEFmeta | GCST90274828 | NRTN | 4 | 21.9616246945877 | 19.7825796391178 | scenario_2% | 0.02 | 26743 | 456520 | 0.0975 | 0.1934 | 0.566 | 0.871 | 0.9787 | 0.9979 | 1.13461769202034 |
| sens | HFrEFmeta | GCST90274828 | NRTN | 4 | 21.9616246945877 | 19.7825796391178 | scenario_5% | 0.05 | 26743 | 456520 | 0.1814 | 0.4093 | 0.9196 | 0.9983 | 1 | 1 | 1.08245219126851 |
| sens | HFrEFmeta | GCST90274829 | NTF3 | 12 | 24.0319306032925 | 19.5347321110716 | empirical_F_mean | 0.019543409000181 | 26743 | 456520 | 0.0962 | 0.19 | 0.5564 | 0.8634 | 0.9763 | 0.9975 | 1.13632948275433 |
| sens | HFrEFmeta | GCST90274829 | NTF3 | 12 | 24.0319306032925 | 19.5347321110716 | empirical_F_min | 0.0158910099586168 | 26743 | 456520 | 0.0856 | 0.1625 | 0.4742 | 0.7868 | 0.9446 | 0.9902 | 1.15279594195624 |
| sens | HFrEFmeta | GCST90274829 | NTF3 | 12 | 24.0319306032925 | 19.5347321110716 | scenario_1% | 0.01 | 26743 | 456520 | 0.068 | 0.1178 | 0.324 | 0.5892 | 0.805 | 0.9259 | 1.19853882461236 |
| sens | HFrEFmeta | GCST90274829 | NTF3 | 12 | 24.0319306032925 | 19.5347321110716 | scenario_2% | 0.02 | 26743 | 456520 | 0.0975 | 0.1934 | 0.566 | 0.871 | 0.9787 | 0.9979 | 1.13461769202034 |
| sens | HFrEFmeta | GCST90274829 | NTF3 | 12 | 24.0319306032925 | 19.5347321110716 | scenario_5% | 0.05 | 26743 | 456520 | 0.1814 | 0.4093 | 0.9196 | 0.9983 | 1 | 1 | 1.08245219126851 |
| main | HFrEFmeta | GCST90274831 | OSM | 3 | 58.3030393237461 | 30.1061922644664 | empirical_F_mean | 0.0118259319978907 | 26743 | 456520 | 0.0736 | 0.1317 | 0.3726 | 0.6616 | 0.8657 | 0.9594 | 1.18035774595568 |
| sens | HFrEFmeta | GCST90274831 | OSM | 13 | 30.4127506961317 | 20.1197752572989 | empirical_F_mean | 0.0267819201187874 | 26743 | 456520 | 0.1167 | 0.244 | 0.6917 | 0.9471 | 0.996 | 0.9999 | 1.11489901512169 |
| main | HFrEFmeta | GCST90274831 | OSM | 3 | 58.3030393237461 | 30.1061922644664 | empirical_F_min | 0.0061182717165879 | 26743 | 456520 | 0.0556 | 0.0878 | 0.2165 | 0.4011 | 0.5968 | 0.7591 | 1.26589124762983 |
| sens | HFrEFmeta | GCST90274831 | OSM | 13 | 30.4127506961317 | 20.1197752572989 | empirical_F_min | 0.0177301352164709 | 26743 | 456520 | 0.091 | 0.1763 | 0.5167 | 0.8291 | 0.9637 | 0.995 | 1.14381861707559 |
| main | HFrEFmeta | GCST90274831 | OSM | 3 | 58.3030393237461 | 30.1061922644664 | scenario_1% | 0.01 | 26743 | 456520 | 0.068 | 0.1178 | 0.324 | 0.5892 | 0.805 | 0.9259 | 1.19853882461236 |
| sens | HFrEFmeta | GCST90274831 | OSM | 13 | 30.4127506961317 | 20.1197752572989 | scenario_1% | 0.01 | 26743 | 456520 | 0.068 | 0.1178 | 0.324 | 0.5892 | 0.805 | 0.9259 | 1.19853882461236 |
| main | HFrEFmeta | GCST90274831 | OSM | 3 | 58.3030393237461 | 30.1061922644664 | scenario_2% | 0.02 | 26743 | 456520 | 0.0975 | 0.1934 | 0.566 | 0.871 | 0.9787 | 0.9979 | 1.13461769202034 |
| sens | HFrEFmeta | GCST90274831 | OSM | 13 | 30.4127506961317 | 20.1197752572989 | scenario_2% | 0.02 | 26743 | 456520 | 0.0975 | 0.1934 | 0.566 | 0.871 | 0.9787 | 0.9979 | 1.13461769202034 |
| main | HFrEFmeta | GCST90274831 | OSM | 3 | 58.3030393237461 | 30.1061922644664 | scenario_5% | 0.05 | 26743 | 456520 | 0.1814 | 0.4093 | 0.9196 | 0.9983 | 1 | 1 | 1.08245219126851 |
| sens | HFrEFmeta | GCST90274831 | OSM | 13 | 30.4127506961317 | 20.1197752572989 | scenario_5% | 0.05 | 26743 | 456520 | 0.1814 | 0.4093 | 0.9196 | 0.9983 | 1 | 1 | 1.08245219126851 |
| main | HFrEFmeta | GCST90274847 | PLAU | 4 | 55.1319056512752 | 40.4527603101732 | empirical_F_mean | 0.0149134818037851 | 26743 | 456520 | 0.0828 | 0.1551 | 0.4507 | 0.7609 | 0.931 | 0.9861 | 1.15828803078513 |
| sens | HFrEFmeta | GCST90274847 | PLAU | 18 | 29.4940834250598 | 19.6020421436004 | empirical_F_mean | 0.0359647538826839 | 26743 | 456520 | 0.1424 | 0.3113 | 0.8137 | 0.9856 | 0.9997 | 1 | 1.09813700984539 |
| main | HFrEFmeta | GCST90274847 | PLAU | 4 | 55.1319056512752 | 40.4527603101732 | empirical_F_min | 0.0109535663349987 | 26743 | 456520 | 0.071 | 0.1251 | 0.3495 | 0.6283 | 0.8391 | 0.9457 | 1.18841268635112 |
| sens | HFrEFmeta | GCST90274847 | PLAU | 18 | 29.4940834250598 | 19.6020421436004 | empirical_F_min | 0.0239185383104014 | 26743 | 456520 | 0.1086 | 0.2227 | 0.6426 | 0.9223 | 0.9918 | 0.9995 | 1.12213161251652 |
| main | HFrEFmeta | GCST90274847 | PLAU | 4 | 55.1319056512752 | 40.4527603101732 | scenario_1% | 0.01 | 26743 | 456520 | 0.068 | 0.1178 | 0.324 | 0.5892 | 0.805 | 0.9259 | 1.19853882461236 |
| sens | HFrEFmeta | GCST90274847 | PLAU | 18 | 29.4940834250598 | 19.6020421436004 | scenario_1% | 0.01 | 26743 | 456520 | 0.068 | 0.1178 | 0.324 | 0.5892 | 0.805 | 0.9259 | 1.19853882461236 |
| main | HFrEFmeta | GCST90274847 | PLAU | 4 | 55.1319056512752 | 40.4527603101732 | scenario_2% | 0.02 | 26743 | 456520 | 0.0975 | 0.1934 | 0.566 | 0.871 | 0.9787 | 0.9979 | 1.13461769202034 |
| sens | HFrEFmeta | GCST90274847 | PLAU | 18 | 29.4940834250598 | 19.6020421436004 | scenario_2% | 0.02 | 26743 | 456520 | 0.0975 | 0.1934 | 0.566 | 0.871 | 0.9787 | 0.9979 | 1.13461769202034 |
| main | HFrEFmeta | GCST90274847 | PLAU | 4 | 55.1319056512752 | 40.4527603101732 | scenario_5% | 0.05 | 26743 | 456520 | 0.1814 | 0.4093 | 0.9196 | 0.9983 | 1 | 1 | 1.08245219126851 |

| analysis | outcome | gcst | gene | n_iv | mean_F | min_F | R2_source | R2_used | case_n | ctrl_n | power_OR1.03 | power_OR1.05 | power_OR1.10 | power_OR1.15 | power_OR1.20 | power_OR1.25 | OR_at_80pct |
|---|---|---|---|---|---|---|---|---|---|---|---|---|---|---|---|---|---|
| sens | HFrEFmeta | GCST90274847 | PLAU | 18 | 29.4940834250598 | 19.6020421436004 | scenario_5% | 0.05 | 26743 | 456520 | 0.1814 | 0.4093 | 0.9196 | 0.9983 | 1 | 1 | 1.08245219126851 |
| sens | HFrEFmeta | GCST90274786 | S100A12 | 10 | 38.9788213653133 | 19.9511111111111 | empirical_F_mean | 0.0263887869833872 | 26743 | 456520 | 0.1156 | 0.2411 | 0.6853 | 0.9442 | 0.9956 | 0.9998 | 1.11581777008957 |
| sens | HFrEFmeta | GCST90274786 | S100A12 | 10 | 38.9788213653133 | 19.9511111111111 | empirical_F_min | 0.0135243880357521 | 26743 | 456520 | 0.0787 | 0.1446 | 0.4162 | 0.7196 | 0.9064 | 0.9773 | 1.16719017714217 |
| sens | HFrEFmeta | GCST90274786 | S100A12 | 10 | 38.9788213653133 | 19.9511111111111 | scenario_1% | 0.01 | 26743 | 456520 | 0.068 | 0.1178 | 0.324 | 0.5892 | 0.805 | 0.9259 | 1.19853882461236 |
| sens | HFrEFmeta | GCST90274786 | S100A12 | 10 | 38.9788213653133 | 19.9511111111111 | scenario_2% | 0.02 | 26743 | 456520 | 0.0975 | 0.1934 | 0.566 | 0.871 | 0.9787 | 0.9979 | 1.13461769202034 |
| sens | HFrEFmeta | GCST90274786 | S100A12 | 10 | 38.9788213653133 | 19.9511111111111 | scenario_5% | 0.05 | 26743 | 456520 | 0.1814 | 0.4093 | 0.9196 | 0.9983 | 1 | 1 | 1.08245219126851 |
| sens | HFrEFmeta | GCST90274834 | SIRT2 | 5 | 20.6118693831831 | 19.5758501112779 | empirical_F_mean | 0.0069858373438129 | 26743 | 456520 | 0.0585 | 0.0946 | 0.2409 | 0.4469 | 0.6541 | 0.8123 | 1.24527493442896 |
| sens | HFrEFmeta | GCST90274834 | SIRT2 | 5 | 20.6118693831831 | 19.5758501112779 | empirical_F_min | 0.0066351725097662 | 26743 | 456520 | 0.0573 | 0.0918 | 0.231 | 0.4286 | 0.6317 | 0.7921 | 1.25303729235028 |
| sens | HFrEFmeta | GCST90274834 | SIRT2 | 5 | 20.6118693831831 | 19.5758501112779 | scenario_1% | 0.01 | 26743 | 456520 | 0.068 | 0.1178 | 0.324 | 0.5892 | 0.805 | 0.9259 | 1.19853882461236 |
| sens | HFrEFmeta | GCST90274834 | SIRT2 | 5 | 20.6118693831831 | 19.5758501112779 | scenario_2% | 0.02 | 26743 | 456520 | 0.0975 | 0.1934 | 0.566 | 0.871 | 0.9787 | 0.9979 | 1.13461769202034 |
| sens | HFrEFmeta | GCST90274834 | SIRT2 | 5 | 20.6118693831831 | 19.5758501112779 | scenario_5% | 0.05 | 26743 | 456520 | 0.1814 | 0.4093 | 0.9196 | 0.9983 | 1 | 1 | 1.08245219126851 |
| main | HFrEFmeta | GCST90274835 | SLAMF1 | 4 | 79.895593326166 | 35.1479591836735 | empirical_F_mean | 0.0215760617060155 | 26743 | 456520 | 0.102 | 0.2052 | 0.5981 | 0.8945 | 0.9855 | 0.9988 | 1.1291603975819 |
| sens | HFrEFmeta | GCST90274835 | SLAMF1 | 12 | 40.6224398912473 | 19.8092429981635 | empirical_F_mean | 0.0329981545712987 | 26743 | 456520 | 0.1341 | 0.2898 | 0.7798 | 0.9779 | 0.9992 | 1 | 1.10274059232521 |
| main | HFrEFmeta | GCST90274835 | SLAMF1 | 4 | 79.895593326166 | 35.1479591836735 | empirical_F_min | 0.0095205815722365 | 26743 | 456520 | 0.0666 | 0.1141 | 0.311 | 0.5685 | 0.7855 | 0.9136 | 1.2042656107291 |
| sens | HFrEFmeta | GCST90274835 | SLAMF1 | 12 | 40.6224398912473 | 19.8092429981635 | empirical_F_min | 0.0161140177494357 | 26743 | 456520 | 0.0863 | 0.1642 | 0.4795 | 0.7923 | 0.9473 | 0.991 | 1.15161897842796 |
| main | HFrEFmeta | GCST90274835 | SLAMF1 | 4 | 79.895593326166 | 35.1479591836735 | scenario_1% | 0.01 | 26743 | 456520 | 0.068 | 0.1178 | 0.324 | 0.5892 | 0.805 | 0.9259 | 1.19853882461236 |
| sens | HFrEFmeta | GCST90274835 | SLAMF1 | 12 | 40.6224398912473 | 19.8092429981635 | scenario_1% | 0.01 | 26743 | 456520 | 0.068 | 0.1178 | 0.324 | 0.5892 | 0.805 | 0.9259 | 1.19853882461236 |
| main | HFrEFmeta | GCST90274835 | SLAMF1 | 4 | 79.895593326166 | 35.1479591836735 | scenario_2% | 0.02 | 26743 | 456520 | 0.0975 | 0.1934 | 0.566 | 0.871 | 0.9787 | 0.9979 | 1.13461769202034 |
| sens | HFrEFmeta | GCST90274835 | SLAMF1 | 12 | 40.6224398912473 | 19.8092429981635 | scenario_2% | 0.02 | 26743 | 456520 | 0.0975 | 0.1934 | 0.566 | 0.871 | 0.9787 | 0.9979 | 1.13461769202034 |
| main | HFrEFmeta | GCST90274835 | SLAMF1 | 4 | 79.895593326166 | 35.1479591836735 | scenario_5% | 0.05 | 26743 | 456520 | 0.1814 | 0.4093 | 0.9196 | 0.9983 | 1 | 1 | 1.08245219126851 |
| sens | HFrEFmeta | GCST90274835 | SLAMF1 | 12 | 40.6224398912473 | 19.8092429981635 | scenario_5% | 0.05 | 26743 | 456520 | 0.1814 | 0.4093 | 0.9196 | 0.9983 | 1 | 1 | 1.08245219126851 |
| sens | HFrEFmeta | GCST90274837 | STAMBP | 6 | 22.8694197632609 | 19.8739001223705 | empirical_F_mean | 0.0092997446928111 | 26743 | 456520 | 0.0659 | 0.1124 | 0.305 | 0.5587 | 0.776 | 0.9073 | 1.2070704553996 |
| sens | HFrEFmeta | GCST90274837 | STAMBP | 6 | 22.8694197632609 | 19.8739001223705 | empirical_F_min | 0.0080832714231128 | 26743 | 456520 | 0.062 | 0.1031 | 0.2715 | 0.5019 | 0.7173 | 0.8647 | 1.22481527671689 |
| sens | HFrEFmeta | GCST90274837 | STAMBP | 6 | 22.8694197632609 | 19.8739001223705 | scenario_1% | 0.01 | 26743 | 456520 | 0.068 | 0.1178 | 0.324 | 0.5892 | 0.805 | 0.9259 | 1.19853882461236 |
| sens | HFrEFmeta | GCST90274837 | STAMBP | 6 | 22.8694197632609 | 19.8739001223705 | scenario_2% | 0.02 | 26743 | 456520 | 0.0975 | 0.1934 | 0.566 | 0.871 | 0.9787 | 0.9979 | 1.13461769202034 |
| sens | HFrEFmeta | GCST90274837 | STAMBP | 6 | 22.8694197632609 | 19.8739001223705 | scenario_5% | 0.05 | 26743 | 456520 | 0.1814 | 0.4093 | 0.9196 | 0.9983 | 1 | 1 | 1.08245219126851 |
| main | HFrEFmeta | GCST90274836 | SULT1A1 | 3 | 125.464550072996 | 29.8173476454294 | empirical_F_mean | 0.0253336394611918 | 26743 | 456520 | 0.1126 | 0.2333 | 0.6675 | 0.9357 | 0.9943 | 0.9997 | 1.11839479440493 |
| sens | HFrEFmeta | GCST90274836 | SULT1A1 | 14 | 45.2071578147715 | 20.4939737034332 | empirical_F_mean | 0.0428294875105746 | 26743 | 456520 | 0.1615 | 0.3601 | 0.8753 | 0.9948 | 0.9999 | 1 | 1.08945991588856 |
| main | HFrEFmeta | GCST90274836 | SULT1A1 | 3 | 125.464550072996 | 29.8173476454294 | empirical_F_min | 0.0060596904046205 | 26743 | 456520 | 0.0554 | 0.0873 | 0.2148 | 0.3979 | 0.5927 | 0.7551 | 1.26746972985173 |
| sens | HFrEFmeta | GCST90274836 | SULT1A1 | 14 | 45.2071578147715 | 20.4939737034332 | empirical_F_min | 0.0194486188138424 | 26743 | 456520 | 0.0959 | 0.1893 | 0.5544 | 0.8618 | 0.9758 | 0.9974 | 1.1366929381177 |
| main | HFrEFmeta | GCST90274836 | SULT1A1 | 3 | 125.464550072996 | 29.8173476454294 | scenario_1% | 0.01 | 26743 | 456520 | 0.068 | 0.1178 | 0.324 | 0.5892 | 0.805 | 0.9259 | 1.19853882461236 |
| sens | HFrEFmeta | GCST90274836 | SULT1A1 | 14 | 45.2071578147715 | 20.4939737034332 | scenario_1% | 0.01 | 26743 | 456520 | 0.068 | 0.1178 | 0.324 | 0.5892 | 0.805 | 0.9259 | 1.19853882461236 |
| main | HFrEFmeta | GCST90274836 | SULT1A1 | 3 | 125.464550072996 | 29.8173476454294 | scenario_2% | 0.02 | 26743 | 456520 | 0.0975 | 0.1934 | 0.566 | 0.871 | 0.9787 | 0.9979 | 1.13461769202034 |
| sens | HFrEFmeta | GCST90274836 | SULT1A1 | 14 | 45.2071578147715 | 20.4939737034332 | scenario_2% | 0.02 | 26743 | 456520 | 0.0975 | 0.1934 | 0.566 | 0.871 | 0.9787 | 0.9979 | 1.13461769202034 |
| main | HFrEFmeta | GCST90274836 | SULT1A1 | 3 | 125.464550072996 | 29.8173476454294 | scenario_5% | 0.05 | 26743 | 456520 | 0.1814 | 0.4093 | 0.9196 | 0.9983 | 1 | 1 | 1.08245219126851 |
| sens | HFrEFmeta | GCST90274836 | SULT1A1 | 14 | 45.2071578147715 | 20.4939737034332 | scenario_5% | 0.05 | 26743 | 456520 | 0.1814 | 0.4093 | 0.9196 | 0.9983 | 1 | 1 | 1.08245219126851 |
| sens | HFrEFmeta | GCST90274838 | TGFA | 11 | 22.8854633205376 | 19.855936 | empirical_F_mean | 0.0170614741233823 | 26743 | 456520 | 0.089 | 0.1713 | 0.5015 | 0.8146 | 0.9576 | 0.9936 | 1.14690069519073 |
| sens | HFrEFmeta | GCST90274838 | TGFA | 11 | 22.8854633205376 | 19.855936 | empirical_F_min | 0.0148059537015262 | 26743 | 456520 | 0.0825 | 0.1543 | 0.448 | 0.7579 | 0.9294 | 0.9856 | 1.15892821850662 |
| sens | HFrEFmeta | GCST90274838 | TGFA | 11 | 22.8854633205376 | 19.855936 | scenario_1% | 0.01 | 26743 | 456520 | 0.068 | 0.1178 | 0.324 | 0.5892 | 0.805 | 0.9259 | 1.19853882461236 |
| sens | HFrEFmeta | GCST90274838 | TGFA | 11 | 22.8854633205376 | 19.855936 | scenario_2% | 0.02 | 26743 | 456520 | 0.0975 | 0.1934 | 0.566 | 0.871 | 0.9787 | 0.9979 | 1.13461769202034 |
| sens | HFrEFmeta | GCST90274838 | TGFA | 11 | 22.8854633205376 | 19.855936 | scenario_5% | 0.05 | 26743 | 456520 | 0.1814 | 0.4093 | 0.9196 | 0.9983 | 1 | 1 | 1.08245219126851 |
| sens | HFrEFmeta | GCST90274818 | TGFB1 | 16 | 21.6038719167864 | 19.5703697206263 | empirical_F_mean | 0.0234289841092008 | 26743 | 456520 | 0.1072 | 0.2191 | 0.6336 | 0.9171 | 0.9908 | 0.9994 | 1.12350746950852 |
| sens | HFrEFmeta | GCST90274818 | TGFB1 | 16 | 21.6038719167864 | 19.5703697206263 | empirical_F_min | 0.0212266157217234 | 26743 | 456520 | 0.101 | 0.2026 | 0.5912 | 0.8897 | 0.9842 | 0.9987 | 1.13031422704894 |
| sens | HFrEFmeta | GCST90274818 | TGFB1 | 16 | 21.6038719167864 | 19.5703697206263 | scenario_1% | 0.01 | 26743 | 456520 | 0.068 | 0.1178 | 0.324 | 0.5892 | 0.805 | 0.9259 | 1.19853882461236 |
| sens | HFrEFmeta | GCST90274818 | TGFB1 | 16 | 21.6038719167864 | 19.5703697206263 | scenario_2% | 0.02 | 26743 | 456520 | 0.0975 | 0.1934 | 0.566 | 0.871 | 0.9787 | 0.9979 | 1.13461769202034 |
| sens | HFrEFmeta | GCST90274818 | TGFB1 | 16 | 21.6038719167864 | 19.5703697206263 | scenario_5% | 0.05 | 26743 | 456520 | 0.1814 | 0.4093 | 0.9196 | 0.9983 | 1 | 1 | 1.08245219126851 |
| sens | HFrEFmeta | GCST90274839 | TNF | 10 | 21.6423557488305 | 19.7894139273356 | empirical_F_mean | 0.0146691611650715 | 26743 | 456520 | 0.0821 | 0.1532 | 0.4447 | 0.754 | 0.9272 | 0.9848 | 1.15975359068814 |
| sens | HFrEFmeta | GCST90274839 | TNF | 10 | 21.6423557488305 | 19.7894139273356 | empirical_F_min | 0.0134149243675158 | 26743 | 456520 | 0.0784 | 0.1438 | 0.4134 | 0.7162 | 0.9042 | 0.9764 | 1.16795543292842 |
| sens | HFrEFmeta | GCST90274839 | TNF | 10 | 21.6423557488305 | 19.7894139273356 | scenario_1% | 0.01 | 26743 | 456520 | 0.068 | 0.1178 | 0.324 | 0.5892 | 0.805 | 0.9259 | 1.19853882461236 |
| sens | HFrEFmeta | GCST90274839 | TNF | 10 | 21.6423557488305 | 19.7894139273356 | scenario_2% | 0.02 | 26743 | 456520 | 0.0975 | 0.1934 | 0.566 | 0.871 | 0.9787 | 0.9979 | 1.13461769202034 |
| sens | HFrEFmeta | GCST90274839 | TNF | 10 | 21.6423557488305 | 19.7894139273356 | scenario_5% | 0.05 | 26743 | 456520 | 0.1814 | 0.4093 | 0.9196 | 0.9983 | 1 | 1 | 1.08245219126851 |
| sens | HFrEFmeta | GCST90274830 | TNFRSF11B | 7 | 43.6596915888625 | 20.3070020829995 | empirical_F_mean | 0.0206838711435681 | 26743 | 456520 | 0.0994 | 0.1985 | 0.5802 | 0.8817 | 0.982 | 0.9984 | 1.13216792877313 |
| sens | HFrEFmeta | GCST90274830 | TNFRSF11B | 7 | 43.6596915888625 | 20.3070020829995 | empirical_F_min | 0.0096357142351311 | 26743 | 456520 | 0.0669 | 0.115 | 0.3141 | 0.5735 | 0.7903 | 0.9167 | 1.20284644511988 |
| sens | HFrEFmeta | GCST90274830 | TNFRSF11B | 7 | 43.6596915888625 | 20.3070020829995 | scenario_1% | 0.01 | 26743 | 456520 | 0.068 | 0.1178 | 0.324 | 0.5892 | 0.805 | 0.9259 | 1.19853882461236 |
| sens | HFrEFmeta | GCST90274830 | TNFRSF11B | 7 | 43.6596915888625 | 20.3070020829995 | scenario_2% | 0.02 | 26743 | 456520 | 0.0975 | 0.1934 | 0.566 | 0.871 | 0.9787 | 0.9979 | 1.13461769202034 |
| sens | HFrEFmeta | GCST90274830 | TNFRSF11B | 7 | 43.6596915888625 | 20.3070020829995 | scenario_5% | 0.05 | 26743 | 456520 | 0.1814 | 0.4093 | 0.9196 | 0.9983 | 1 | 1 | 1.08245219126851 |
| sens | HFrEFmeta | GCST90274841 | TNFRSF9 | 15 | 29.0490838951711 | 19.9100594530321 | empirical_F_mean | 0.0295193286026649 | 26743 | 456520 | 0.1244 | 0.2643 | 0.7335 | 0.9638 | 0.9981 | 1 | 1.10904654293448 |
| sens | HFrEFmeta | GCST90274841 | TNFRSF9 | 15 | 29.0490838951711 | 19.9100594530321 | empirical_F_min | 0.0202448964637027 | 26743 | 456520 | 0.0982 | 0.1952 | 0.5711 | 0.875 | 0.98 | 0.9981 | 1.13372519112798 |
| sens | HFrEFmeta | GCST90274841 | TNFRSF9 | 15 | 29.0490838951711 | 19.9100594530321 | scenario_1% | 0.01 | 26743 | 456520 | 0.068 | 0.1178 | 0.324 | 0.5892 | 0.805 | 0.9259 | 1.19853882461236 |
| sens | HFrEFmeta | GCST90274841 | TNFRSF9 | 15 | 29.0490838951711 | 19.9100594530321 | scenario_2% | 0.02 | 26743 | 456520 | 0.0975 | 0.1934 | 0.566 | 0.871 | 0.9787 | 0.9979 | 1.13461769202034 |
| sens | HFrEFmeta | GCST90274841 | TNFRSF9 | 15 | 29.0490838951711 | 19.9100594530321 | scenario_5% | 0.05 | 26743 | 456520 | 0.1814 | 0.4093 | 0.9196 | 0.9983 | 1 | 1 | 1.08245219126851 |
| main | HFrEFmeta | GCST90274843 | TNFSF10 | 3 | 101.797601117176 | 30.8119074978455 | empirical_F_mean | 0.0205876345062527 | 26743 | 456520 | 0.0992 | 0.1978 | 0.5782 | 0.8803 | 0.9815 | 0.9983 | 1.13250477399045 |

| analysis | outcome | gcst | gene | n_iv | mean_F | min_F | R2_source | R2_used | case_n | ctrl_n | power_OR1.03 | power_OR1.05 | power_OR1.10 | power_OR1.15 | power_OR1.20 | power_OR1.25 | OR_at_80pct |
|---|---|---|---|---|---|---|---|---|---|---|---|---|---|---|---|---|---|
| sens | HFrEFmeta | GCST90274843 | TNFSF10 | 13 | 39.7156780050726 | 19.6059503477637 | empirical_F_mean | 0.0349521900719166 | 26743 | 456520 | 0.1396 | 0.304 | 0.8027 | 0.9833 | 0.9995 | 1 | 1.09963899251013 |
| main | HFrEFmeta | GCST90274843 | TNFSF10 | 3 | 101.797601117176 | 30.8119074978455 | empirical_F_min | 0.0062613899758886 | 26743 | 456520 | 0.0561 | 0.0889 | 0.2205 | 0.4088 | 0.6067 | 0.7687 | 1.26214514152689 |
| sens | HFrEFmeta | GCST90274843 | TNFSF10 | 13 | 39.7156780050726 | 19.6059503477637 | empirical_F_min | 0.0172779394581727 | 26743 | 456520 | 0.0897 | 0.1729 | 0.5065 | 0.8194 | 0.9597 | 0.9941 | 1.14588182315004 |
| main | HFrEFmeta | GCST90274843 | TNFSF10 | 3 | 101.797601117176 | 30.8119074978455 | scenario_1% | 0.01 | 26743 | 456520 | 0.068 | 0.1178 | 0.324 | 0.5892 | 0.805 | 0.9259 | 1.19853882461236 |
| sens | HFrEFmeta | GCST90274843 | TNFSF10 | 13 | 39.7156780050726 | 19.6059503477637 | scenario_1% | 0.01 | 26743 | 456520 | 0.068 | 0.1178 | 0.324 | 0.5892 | 0.805 | 0.9259 | 1.19853882461236 |
| main | HFrEFmeta | GCST90274843 | TNFSF10 | 3 | 101.797601117176 | 30.8119074978455 | scenario_2% | 0.02 | 26743 | 456520 | 0.0975 | 0.1934 | 0.566 | 0.871 | 0.9787 | 0.9979 | 1.13461769202034 |
| sens | HFrEFmeta | GCST90274843 | TNFSF10 | 13 | 39.7156780050726 | 19.6059503477637 | scenario_2% | 0.02 | 26743 | 456520 | 0.0975 | 0.1934 | 0.566 | 0.871 | 0.9787 | 0.9979 | 1.13461769202034 |
| main | HFrEFmeta | GCST90274843 | TNFSF10 | 3 | 101.797601117176 | 30.8119074978455 | scenario_5% | 0.05 | 26743 | 456520 | 0.1814 | 0.4093 | 0.9196 | 0.9983 | 1 | 1 | 1.08245219126851 |
| sens | HFrEFmeta | GCST90274843 | TNFSF10 | 13 | 39.7156780050726 | 19.6059503477637 | scenario_5% | 0.05 | 26743 | 456520 | 0.1814 | 0.4093 | 0.9196 | 0.9983 | 1 | 1 | 1.08245219126851 |
| main | HFrEFmeta | GCST90274844 | TNFSF11 | 3 | 125.860629074053 | 87.4869946492271 | empirical_F_mean | 0.0254129377471277 | 26743 | 456520 | 0.1128 | 0.2339 | 0.6689 | 0.9364 | 0.9944 | 0.9997 | 1.11819522877206 |
| sens | HFrEFmeta | GCST90274844 | TNFSF11 | 16 | 40.9599670375742 | 19.6500334150145 | empirical_F_mean | 0.0443620962937333 | 26743 | 456520 | 0.1657 | 0.3708 | 0.8863 | 0.9959 | 1 | 1 | 1.08781456302734 |
| main | HFrEFmeta | GCST90274844 | TNFSF11 | 3 | 125.860629074053 | 87.4869946492271 | empirical_F_min | 0.0177105310084247 | 26743 | 456520 | 0.0909 | 0.1762 | 0.5163 | 0.8287 | 0.9635 | 0.995 | 1.14390629424354 |
| sens | HFrEFmeta | GCST90274844 | TNFSF11 | 16 | 40.9599670375742 | 19.6500334150145 | empirical_F_min | 0.021312906280183 | 26743 | 456520 | 0.1012 | 0.2032 | 0.5929 | 0.8909 | 0.9845 | 0.9987 | 1.13002649131953 |
| main | HFrEFmeta | GCST90274844 | TNFSF11 | 3 | 125.860629074053 | 87.4869946492271 | scenario_1% | 0.01 | 26743 | 456520 | 0.068 | 0.1178 | 0.324 | 0.5892 | 0.805 | 0.9259 | 1.19853882461236 |
| sens | HFrEFmeta | GCST90274844 | TNFSF11 | 16 | 40.9599670375742 | 19.6500334150145 | scenario_1% | 0.01 | 26743 | 456520 | 0.068 | 0.1178 | 0.324 | 0.5892 | 0.805 | 0.9259 | 1.19853882461236 |
| main | HFrEFmeta | GCST90274844 | TNFSF11 | 3 | 125.860629074053 | 87.4869946492271 | scenario_2% | 0.02 | 26743 | 456520 | 0.0975 | 0.1934 | 0.566 | 0.871 | 0.9787 | 0.9979 | 1.13461769202034 |
| sens | HFrEFmeta | GCST90274844 | TNFSF11 | 16 | 40.9599670375742 | 19.6500334150145 | scenario_2% | 0.02 | 26743 | 456520 | 0.0975 | 0.1934 | 0.566 | 0.871 | 0.9787 | 0.9979 | 1.13461769202034 |
| main | HFrEFmeta | GCST90274844 | TNFSF11 | 3 | 125.860629074053 | 87.4869946492271 | scenario_5% | 0.05 | 26743 | 456520 | 0.1814 | 0.4093 | 0.9196 | 0.9983 | 1 | 1 | 1.08245219126851 |
| sens | HFrEFmeta | GCST90274844 | TNFSF11 | 16 | 40.9599670375742 | 19.6500334150145 | scenario_5% | 0.05 | 26743 | 456520 | 0.1814 | 0.4093 | 0.9196 | 0.9983 | 1 | 1 | 1.08245219126851 |
| main | HFrEFmeta | GCST90274846 | TNFSF12 | 3 | 50.6837419398549 | 30.647296 | empirical_F_mean | 0.0102857659998625 | 26743 | 456520 | 0.0689 | 0.12 | 0.3317 | 0.6012 | 0.8158 | 0.9324 | 1.19533956350229 |
| sens | HFrEFmeta | GCST90274846 | TNFSF12 | 19 | 26.1317438692061 | 19.569376615915 | empirical_F_mean | 0.0336426820231614 | 26743 | 456520 | 0.1359 | 0.2945 | 0.7876 | 0.9798 | 0.9993 | 1 | 1.10168627325022 |
| main | HFrEFmeta | GCST90274846 | TNFSF12 | 3 | 50.6837419398549 | 30.647296 | empirical_F_min | 0.0062280081720107 | 26743 | 456520 | 0.056 | 0.0886 | 0.2196 | 0.407 | 0.6044 | 0.7665 | 1.26300528402148 |
| sens | HFrEFmeta | GCST90274846 | TNFSF12 | 19 | 26.1317438692061 | 19.569376615915 | empirical_F_min | 0.0252053287490746 | 26743 | 456520 | 0.1123 | 0.2323 | 0.6653 | 0.9346 | 0.9941 | 0.9997 | 1.11871981867059 |
| main | HFrEFmeta | GCST90274846 | TNFSF12 | 3 | 50.6837419398549 | 30.647296 | scenario_1% | 0.01 | 26743 | 456520 | 0.068 | 0.1178 | 0.324 | 0.5892 | 0.805 | 0.9259 | 1.19853882461236 |
| sens | HFrEFmeta | GCST90274846 | TNFSF12 | 19 | 26.1317438692061 | 19.569376615915 | scenario_1% | 0.01 | 26743 | 456520 | 0.068 | 0.1178 | 0.324 | 0.5892 | 0.805 | 0.9259 | 1.19853882461236 |
| main | HFrEFmeta | GCST90274846 | TNFSF12 | 3 | 50.6837419398549 | 30.647296 | scenario_2% | 0.02 | 26743 | 456520 | 0.0975 | 0.1934 | 0.566 | 0.871 | 0.9787 | 0.9979 | 1.13461769202034 |
| sens | HFrEFmeta | GCST90274846 | TNFSF12 | 19 | 26.1317438692061 | 19.569376615915 | scenario_2% | 0.02 | 26743 | 456520 | 0.0975 | 0.1934 | 0.566 | 0.871 | 0.9787 | 0.9979 | 1.13461769202034 |
| main | HFrEFmeta | GCST90274846 | TNFSF12 | 3 | 50.6837419398549 | 30.647296 | scenario_5% | 0.05 | 26743 | 456520 | 0.1814 | 0.4093 | 0.9196 | 0.9983 | 1 | 1 | 1.08245219126851 |
| sens | HFrEFmeta | GCST90274846 | TNFSF12 | 19 | 26.1317438692061 | 19.569376615915 | scenario_5% | 0.05 | 26743 | 456520 | 0.1814 | 0.4093 | 0.9196 | 0.9983 | 1 | 1 | 1.08245219126851 |
| sens | HFrEFmeta | GCST90274842 | TNFSF14 | 12 | 46.8295750591978 | 20.0490086879038 | empirical_F_mean | 0.0380243170040157 | 26743 | 456520 | 0.1481 | 0.3261 | 0.8345 | 0.9894 | 0.9998 | 1 | 1.09527716438621 |
| sens | HFrEFmeta | GCST90274842 | TNFSF14 | 12 | 46.8295750591978 | 20.0490086879038 | empirical_F_min | 0.0163087923659389 | 26743 | 456520 | 0.0868 | 0.1656 | 0.484 | 0.7971 | 0.9496 | 0.9916 | 1.15061290286872 |
| sens | HFrEFmeta | GCST90274842 | TNFSF14 | 12 | 46.8295750591978 | 20.0490086879038 | scenario_1% | 0.01 | 26743 | 456520 | 0.068 | 0.1178 | 0.324 | 0.5892 | 0.805 | 0.9259 | 1.19853882461236 |
| sens | HFrEFmeta | GCST90274842 | TNFSF14 | 12 | 46.8295750591978 | 20.0490086879038 | scenario_2% | 0.02 | 26743 | 456520 | 0.0975 | 0.1934 | 0.566 | 0.871 | 0.9787 | 0.9979 | 1.13461769202034 |
| sens | HFrEFmeta | GCST90274842 | TNFSF14 | 12 | 46.8295750591978 | 20.0490086879038 | scenario_5% | 0.05 | 26743 | 456520 | 0.1814 | 0.4093 | 0.9196 | 0.9983 | 1 | 1 | 1.08245219126851 |
| sens | HFrEFmeta | GCST90274845 | TSLP | 9 | 21.3295769216708 | 19.6714585166399 | empirical_F_mean | 0.0130117199167926 | 26743 | 456520 | 0.0772 | 0.1407 | 0.4032 | 0.703 | 0.8955 | 0.9729 | 1.17086505093452 |
| sens | HFrEFmeta | GCST90274845 | TSLP | 9 | 21.3295769216708 | 19.6714585166399 | empirical_F_min | 0.0120015638327917 | 26743 | 456520 | 0.0741 | 0.133 | 0.3771 | 0.668 | 0.8705 | 0.9617 | 1.17885431710385 |
| sens | HFrEFmeta | GCST90274845 | TSLP | 9 | 21.3295769216708 | 19.6714585166399 | scenario_1% | 0.01 | 26743 | 456520 | 0.068 | 0.1178 | 0.324 | 0.5892 | 0.805 | 0.9259 | 1.19853882461236 |
| sens | HFrEFmeta | GCST90274845 | TSLP | 9 | 21.3295769216708 | 19.6714585166399 | scenario_2% | 0.02 | 26743 | 456520 | 0.0975 | 0.1934 | 0.566 | 0.871 | 0.9787 | 0.9979 | 1.13461769202034 |
| sens | HFrEFmeta | GCST90274845 | TSLP | 9 | 21.3295769216708 | 19.6714585166399 | scenario_5% | 0.05 | 26743 | 456520 | 0.1814 | 0.4093 | 0.9196 | 0.9983 | 1 | 1 | 1.08245219126851 |
| sens | HFrEFmeta | GCST90274848 | VEGFA | 16 | 25.8485656740253 | 19.634066587396 | empirical_F_mean | 0.0280242102325378 | 26743 | 456520 | 0.1202 | 0.2532 | 0.7113 | 0.9554 | 0.9971 | 0.9999 | 1.11213115734311 |
| sens | HFrEFmeta | GCST90274848 | VEGFA | 16 | 25.8485656740253 | 19.634066587396 | empirical_F_min | 0.0212956113187405 | 26743 | 456520 | 0.1012 | 0.2031 | 0.5925 | 0.8906 | 0.9844 | 0.9987 | 1.13008401172506 |
| sens | HFrEFmeta | GCST90274848 | VEGFA | 16 | 25.8485656740253 | 19.634066587396 | scenario_1% | 0.01 | 26743 | 456520 | 0.068 | 0.1178 | 0.324 | 0.5892 | 0.805 | 0.9259 | 1.19853882461236 |
| sens | HFrEFmeta | GCST90274848 | VEGFA | 16 | 25.8485656740253 | 19.634066587396 | scenario_2% | 0.02 | 26743 | 456520 | 0.0975 | 0.1934 | 0.566 | 0.871 | 0.9787 | 0.9979 | 1.13461769202034 |
| sens | HFrEFmeta | GCST90274848 | VEGFA | 16 | 25.8485656740253 | 19.634066587396 | scenario_5% | 0.05 | 26743 | 456520 | 0.1814 | 0.4093 | 0.9196 | 0.9983 | 1 | 1 | 1.08245219126851 |

| analysis | outcome | R2_source | n_proteins | N_eff | median_R2_used | min_R2_used | max_R2_used | power_OR1.10_min | power_OR1.10_max | alpha_bonferroni | median_power_OR1.10_bonferroni | OR_at_80pct_median | OR_at_80pct_min | OR_at_80pct_max | median_power_OR1.03 | median_power_OR1.05 | median_power_OR1.10 | median_power_OR1.15 | median_power_OR1.20 | median_power_OR1.25 |
|---|---|---|---|---|---|---|---|---|---|---|---|---|---|---|---|---|---|---|---|---|
| main | HFpEF_BBJ | empirical_F_mean | 31 | 6904 | 0.02831 | 0.00787 | 0.20086 | 0.104 | 0.9433 | 0.00161 | 0.0341 | 1.224 | 1.078 | 1.482 | 0.061 | 0.1006 | 0.2643 | 0.4942 | 0.7157 | 0.8697 |
| main | HFpEF_BBJ | empirical_F_min | 31 | 6904 | 0.01041 | 0.00605 | 0.02752 | 0.0893 | 0.2582 | 0.00161 | 0.0095 | 1.404 | 1.228 | 1.574 | 0.0437 | 0.061 | 0.1243 | 0.2176 | 0.335 | 0.4643 |
| main | HFpEF_BBJ | scenario_1% | 31 | 6904 | 0.01 | 0.01 | 0.01 | 0.1211 | 0.1211 | 0.00161 | 0.0091 | 1.414 | 1.414 | 1.414 | 0.0432 | 0.06 | 0.1211 | 0.2107 | 0.324 | 0.4495 |
| main | HFpEF_BBJ | scenario_2% | 31 | 6904 | 0.02 | 0.02 | 0.02 | 0.1998 | 0.1998 | 0.00161 | 0.0209 | 1.273 | 1.273 | 1.273 | 0.0534 | 0.0827 | 0.1998 | 0.3726 | 0.566 | 0.7365 |
| main | HFpEF_BBJ | scenario_5% | 31 | 6904 | 0.05 | 0.05 | 0.05 | 0.4236 | 0.4236 | 0.00161 | 0.0828 | 1.164 | 1.164 | 1.164 | 0.0791 | 0.146 | 0.4236 | 0.7342 | 0.9196 | 0.9839 |
| sens | HFpEF_BBJ | empirical_F_mean | 91 | 6904 | 0.03139 | 0.00836 | 0.26501 | 0.1079 | 0.9826 | 0.000549 | 0.0199 | 1.212 | 1.068 | 1.464 | 0.0636 | 0.1071 | 0.2878 | 0.5353 | 0.7593 | 0.9012 |
| sens | HFpEF_BBJ | empirical_F_min | 91 | 6904 | 0.01989 | 0.00814 | 0.04705 | 0.1062 | 0.403 | 0.000549 | 0.0096 | 1.274 | 1.169 | 1.472 | 0.0533 | 0.0825 | 0.199 | 0.3709 | 0.5638 | 0.7343 |
| sens | HFpEF_BBJ | scenario_1% | 91 | 6904 | 0.01 | 0.01 | 0.01 | 0.1211 | 0.1211 | 0.000549 | 0.0038 | 1.414 | 1.414 | 1.414 | 0.0432 | 0.06 | 0.1211 | 0.2107 | 0.324 | 0.4495 |
| sens | HFpEF_BBJ | scenario_2% | 91 | 6904 | 0.02 | 0.02 | 0.02 | 0.1998 | 0.1998 | 0.000549 | 0.0097 | 1.273 | 1.273 | 1.273 | 0.0534 | 0.0827 | 0.1998 | 0.3726 | 0.566 | 0.7365 |
| sens | HFpEF_BBJ | scenario_5% | 91 | 6904 | 0.05 | 0.05 | 0.05 | 0.4236 | 0.4236 | 0.000549 | 0.0457 | 1.164 | 1.164 | 1.164 | 0.0791 | 0.146 | 0.4236 | 0.7342 | 0.9196 | 0.9839 |
| main | HFpEFmeta | empirical_F_mean | 26 | 25263 | 0.02537 | 0.00751 | 0.20086 | 0.2555 | 1 | 0.00192 | 0.2398 | 1.118 | 1.04 | 1.235 | 0.1127 | 0.2336 | 0.6682 | 0.936 | 0.9944 | 0.9997 |
| main | HFpEFmeta | empirical_F_min | 26 | 25263 | 0.00826 | 0.00605 | 0.02202 | 0.2147 | 0.6068 | 0.00192 | 0.0413 | 1.222 | 1.128 | 1.268 | 0.0625 | 0.1044 | 0.2762 | 0.5102 | 0.7262 | 0.8715 |
| main | HFpEFmeta | scenario_1% | 26 | 25263 | 0.01 | 0.01 | 0.01 | 0.324 | 0.324 | 0.00192 | 0.055 | 1.199 | 1.199 | 1.199 | 0.068 | 0.1178 | 0.324 | 0.5892 | 0.805 | 0.9259 |
| main | HFpEFmeta | scenario_2% | 26 | 25263 | 0.02 | 0.02 | 0.02 | 0.566 | 0.566 | 0.00192 | 0.1646 | 1.135 | 1.135 | 1.135 | 0.0975 | 0.1934 | 0.566 | 0.871 | 0.9787 | 0.9979 |
| main | HFpEFmeta | scenario_5% | 26 | 25263 | 0.05 | 0.05 | 0.05 | 0.9196 | 0.9196 | 0.00192 | 0.6029 | 1.082 | 1.082 | 1.082 | 0.1814 | 0.4093 | 0.9196 | 0.9983 | 1 | 1 |
| sens | HFpEFmeta | empirical_F_mean | 91 | 25263 | 0.02343 | 0.00581 | 0.26024 | 0.2079 | 1 | 0.000549 | 0.1242 | 1.124 | 1.035 | 1.274 | 0.1072 | 0.2191 | 0.6336 | 0.9171 | 0.9908 | 0.9994 |
| sens | HFpEFmeta | empirical_F_min | 91 | 25263 | 0.01471 | 0.0053 | 0.04168 | 0.1935 | 0.8665 | 0.000549 | 0.0513 | 1.159 | 1.091 | 1.291 | 0.0822 | 0.1536 | 0.4457 | 0.7552 | 0.9279 | 0.9851 |
| sens | HFpEFmeta | scenario_1% | 91 | 25263 | 0.01 | 0.01 | 0.01 | 0.324 | 0.324 | 0.000549 | 0.0255 | 1.199 | 1.199 | 1.199 | 0.068 | 0.1178 | 0.324 | 0.5892 | 0.805 | 0.9259 |
| sens | HFpEFmeta | scenario_2% | 91 | 25263 | 0.02 | 0.02 | 0.02 | 0.566 | 0.566 | 0.000549 | 0.0919 | 1.135 | 1.135 | 1.135 | 0.0975 | 0.1934 | 0.566 | 0.871 | 0.9787 | 0.9979 |
| sens | HFpEFmeta | scenario_5% | 91 | 25263 | 0.05 | 0.05 | 0.05 | 0.9196 | 0.9196 | 0.000549 | 0.463 | 1.082 | 1.082 | 1.082 | 0.1814 | 0.4093 | 0.9196 | 0.9983 | 1 | 1 |
| main | HFrEFmeta | empirical_F_mean | 26 | 25263 | 0.02537 | 0.00751 | 0.20086 | 0.2555 | 1 | 0.00192 | 0.2398 | 1.118 | 1.04 | 1.235 | 0.1127 | 0.2336 | 0.6682 | 0.936 | 0.9944 | 0.9997 |
| main | HFrEFmeta | empirical_F_min | 26 | 25263 | 0.00826 | 0.00605 | 0.02202 | 0.2147 | 0.6068 | 0.00192 | 0.0413 | 1.222 | 1.128 | 1.268 | 0.0625 | 0.1044 | 0.2762 | 0.5102 | 0.7262 | 0.8715 |
| main | HFrEFmeta | scenario_1% | 26 | 25263 | 0.01 | 0.01 | 0.01 | 0.324 | 0.324 | 0.00192 | 0.055 | 1.199 | 1.199 | 1.199 | 0.068 | 0.1178 | 0.324 | 0.5892 | 0.805 | 0.9259 |
| main | HFrEFmeta | scenario_2% | 26 | 25263 | 0.02 | 0.02 | 0.02 | 0.566 | 0.566 | 0.00192 | 0.1646 | 1.135 | 1.135 | 1.135 | 0.0975 | 0.1934 | 0.566 | 0.871 | 0.9787 | 0.9979 |
| main | HFrEFmeta | scenario_5% | 26 | 25263 | 0.05 | 0.05 | 0.05 | 0.9196 | 0.9196 | 0.00192 | 0.6029 | 1.082 | 1.082 | 1.082 | 0.1814 | 0.4093 | 0.9196 | 0.9983 | 1 | 1 |
| sens | HFrEFmeta | empirical_F_mean | 91 | 25263 | 0.02343 | 0.00581 | 0.26024 | 0.2079 | 1 | 0.000549 | 0.1242 | 1.124 | 1.035 | 1.274 | 0.1072 | 0.2191 | 0.6336 | 0.9171 | 0.9908 | 0.9994 |
| sens | HFrEFmeta | empirical_F_min | 91 | 25263 | 0.01471 | 0.0053 | 0.04168 | 0.1935 | 0.8665 | 0.000549 | 0.0513 | 1.159 | 1.091 | 1.291 | 0.0822 | 0.1536 | 0.4457 | 0.7552 | 0.9279 | 0.9851 |
| sens | HFrEFmeta | scenario_1% | 91 | 25263 | 0.01 | 0.01 | 0.01 | 0.324 | 0.324 | 0.000549 | 0.0255 | 1.199 | 1.199 | 1.199 | 0.068 | 0.1178 | 0.324 | 0.5892 | 0.805 | 0.9259 |
| sens | HFrEFmeta | scenario_2% | 91 | 25263 | 0.02 | 0.02 | 0.02 | 0.566 | 0.566 | 0.000549 | 0.0919 | 1.135 | 1.135 | 1.135 | 0.0975 | 0.1934 | 0.566 | 0.871 | 0.9787 | 0.9979 |
| sens | HFrEFmeta | scenario_5% | 91 | 25263 | 0.05 | 0.05 | 0.05 | 0.9196 | 0.9196 | 0.000549 | 0.463 | 1.082 | 1.082 | 1.082 | 0.1814 | 0.4093 | 0.9196 | 0.9983 | 1 | 1 |

| outcome | gcst | gene | qualifying_cohorts | lead_snp | lead_chr | lead_pos | window | n_exp_window | n_matched | n_snps | n_signal_window | n_signal_in_coloc | PP.H0 | PP.H1 | PP.H2 | PP.H3 | PP.H4 | conclusion | note |
|---|---|---|---|---|---|---|---|---|---|---|---|---|---|---|---|---|---|---|---|
| HFpEF_BBJ | GCST90274774 | CD6 | HFpEF_BBJ | rs11230555 | 11 | 60763134 | 11:60263134-61263134 | 3763 | 1496 | 1488 | 688 | 386 | 0 | 0.938520925479549 | 0 | 0.0410534851428091 | 0.0204255893776832 | not_supported | sdY estimated from MAF/varbeta; priors p1=p2=1e-4, p12=1e-5 |
| HFpEFmeta | GCST90274774 | CD6 | HFpEF_BBJ | rs11230555 | 11 | 60763134 | 11:60263134-61263134 | 3763 | 1316 | 1310 | 688 | 356 | 0 | 0.971821004550504 | 0 | 0.0232087855457353 | 0.0049702099036606 | not_supported | sdY estimated from MAF/varbeta; priors p1=p2=1e-4, p12=1e-5 |
| HFpEF_BBJ | GCST90274781 | CXCL11 | HFpEFmeta | rs75612655 | 7 | 101594247 | 7:101094247-102094247 | 4159 | 1914 | 1880 | 12 | 0 | 0.767116219188407 | 0.175416701456627 | 0.0422815915499256 | 0.0096630220604958 | 0.0055224657445457 | not_assessable_signal_not_covered | 0/12 exposure-signal SNPs (p<1e-5) entered the rsID-matched set; outcome panel lacks MAF<1% variants and low-frequency pQTL signals; posterior probabilities not interpretable |
| HFpEFmeta | GCST90274781 | CXCL11 | HFpEFmeta | rs75612655 | 7 | 101594247 | 7:101094247-102094247 | 4159 | 1636 | 1609 | 12 | 0 | 0.812663996181935 | 0.164426913780795 | 0.0178731762234948 | 0.0036148720630216 | 0.0014210417507535 | not_assessable_signal_not_covered | 0/12 exposure-signal SNPs (p<1e-5) entered the rsID-matched set; outcome panel lacks MAF<1% variants and low-frequency pQTL signals; posterior probabilities not interpretable |
| HFpEF_BBJ | GCST90274787 | FGF19 | HFpEFmeta | rs79439490 | 1 | 193891487 | 1:193391487-194391487 | 5090 | 2413 | 2368 | 1 | 0 | 0.844356057220442 | 0.0731638952087618 | 0.0734365014137909 | 0.006360628446009 | 0.0026829177109967 | not_assessable_signal_not_covered | 0/1 exposure-signal SNPs (p<1e-5) entered the rsID-matched set; outcome panel lacks MAF<1% variants and low-frequency pQTL signals; posterior probabilities not interpretable |
| HFpEFmeta | GCST90274787 | FGF19 | HFpEFmeta | rs79439490 | 1 | 193891487 | 1:193391487-194391487 | 5090 | 1855 | 1833 | 1 | 0 | 0.876519190380089 | 0.0618819253661157 | 0.0558234580328285 | 0.0039392790064286 | 0.0018361472145378 | not_assessable_signal_not_covered | 0/1 exposure-signal SNPs (p<1e-5) entered the rsID-matched set; outcome panel lacks MAF<1% variants and low-frequency pQTL signals; posterior probabilities not interpretable |
| HFpEF_BBJ | GCST90274790 | FGF5 | HFpEF_BBJ | rs1458038 | 4 | 81164723 | 4:80664723-81664723 | 4118 | 1732 | 1699 | 444 | 196 | 0 | 0.423185852558275 | 0 | 0.0434406754303662 | 0.533373472011364 | not_supported | sdY estimated from MAF/varbeta; priors p1=p2=1e-4, p12=1e-5 |
| HFpEFmeta | GCST90274790 | FGF5 | HFpEF_BBJ | rs1458038 | 4 | 81164723 | 4:80664723-81664723 | 4118 | 1401 | 1372 | 444 | 174 | 0 | 0.489546448748592 | 0 | 0.120679655565993 | 0.389773895685383 | not_supported | sdY estimated from MAF/varbeta; priors p1=p2=1e-4, p12=1e-5 |
| HFpEF_BBJ | GCST90274807 | IL20 | HFpEF_BBJ;HFpEFmeta | rs200680034 | 7 | 76239511 | 7:75739511-76739511 | 4028 | 1966 | 1920 | 1 | 0 | 0.886122150122256 | 0.0575598684625862 | 0.0512642699090298 | 0.0033282495673358 | 0.0017254619387917 | not_assessable_signal_not_covered | 0/1 exposure-signal SNPs (p<1e-5) entered the rsID-matched set; outcome panel lacks MAF<1% variants and low-frequency pQTL signals; posterior probabilities not interpretable |
| HFpEFmeta | GCST90274807 | IL20 | HFpEF_BBJ;HFpEFmeta | rs200680034 | 7 | 76239511 | 7:75739511-76739511 | 4028 | 1479 | 1449 | 1 | 0 | 0.850385613885537 | 0.0415808110301001 | 0.101137009060616 | 0.0049432842589834 | 0.0019532817647627 | not_assessable_signal_not_covered | 0/1 exposure-signal SNPs (p<1e-5) entered the rsID-matched set; outcome panel lacks MAF<1% variants and low-frequency pQTL signals; posterior probabilities not interpretable |
| HFpEF_BBJ | GCST90274829 | NTF3 | HFpEF_BBJ | rs185208766 | 3 | 73021223 | 3:72521223-73521223 | 4111 | 2079 | 2030 | 1 | 0 | 0.809900872072084 | 0.0990821548144554 | 0.0785064754608218 | 0.0096014648155887 | 0.00290903283705 | not_assessable_signal_not_covered | 0/1 exposure-signal SNPs (p<1e-5) entered the rsID-matched set; outcome panel lacks MAF<1% variants and low-frequency pQTL signals; posterior probabilities not interpretable |
| HFpEFmeta | GCST90274829 | NTF3 | HFpEF_BBJ | rs185208766 | 3 | 73021223 | 3:72521223-73521223 | 4111 | 1366 | 1340 | 1 | 0 | 0.886322892131317 | 0.0888558729661298 | 0.0211046661911527 | 0.0021141881001741 | 0.0016023806112264 | not_assessable_signal_not_covered | 0/1 exposure-signal SNPs (p<1e-5) entered the rsID-matched set; outcome panel lacks MAF<1% variants and low-frequency pQTL signals; posterior probabilities not interpretable |
| HFpEF_BBJ | GCST90274836 | SULT1A1 | HFpEFmeta | rs7812322 | 8 | 11410797 | 8:10910797-11910797 | 6318 | 2513 | 2392 | 1 | 0 | 0.815497347262459 | 0.0950753689233881 | 0.0753578310141419 | 0.0087803600684667 | 0.005289092731544 | not_assessable_signal_not_covered | 0/1 exposure-signal SNPs (p<1e-5) entered the rsID-matched set; outcome panel lacks MAF<1% variants and low-frequency pQTL signals; posterior probabilities not interpretable |
| HFpEFmeta | GCST90274836 | SULT1A1 | HFpEFmeta | rs7812322 | 8 | 11410797 | 8:10910797-11910797 | 6318 | 2108 | 2005 | 1 | 0 | 0.833012892734438 | 0.0856091560786846 | 0.0668154609117959 | 0.0068589551583528 | 0.0077035351167287 | not_assessable_signal_not_covered | 0/1 exposure-signal SNPs (p<1e-5) entered the rsID-matched set; outcome panel lacks MAF<1% variants and low-frequency pQTL signals; posterior probabilities not interpretable |
| HFpEF_BBJ | GCST90274830 | TNFRSF11B | HFpEF_BBJ | rs144471361 | 6 | 134519823 | 6:134019823-135019823 | 4188 | 1966 | 1933 | 1 | 0 | 0.867385349031222 | 0.0465903071361625 | 0.0787589033964458 | 0.0042273786763671 | 0.0030380617598028 | not_assessable_signal_not_covered | 0/1 exposure-signal SNPs (p<1e-5) entered the rsID-matched set; outcome panel lacks MAF<1% variants and low-frequency pQTL signals; posterior probabilities not interpretable |
| HFpEFmeta | GCST90274830 | TNFRSF11B | HFpEF_BBJ | rs144471361 | 6 | 134519823 | 6:134019823-135019823 | 4188 | 1548 | 1529 | 1 | 0 | 0.926800285182413 | 0.0392329073046982 | 0.0315746889574649 | 0.0013355494557885 | 0.0010565690996349 | not_assessable_signal_not_covered | 0/1 exposure-signal SNPs (p<1e-5) entered the rsID-matched set; outcome panel lacks MAF<1% variants and low-frequency pQTL signals; posterior probabilities not interpretable |
| HFpEF_BBJ | GCST90274846 | TNFSF12 | HFpEFmeta | rs111641307 | 10 | 51775971 | 10:51275971-52275971 | 2353 | 982 | 957 | 1 | 0 | 0.916081306636272 | 0.0221964851440296 | 0.0590897452306299 | 0.0014305319583902 | 0.001201931030678 | not_assessable_signal_not_covered | 0/1 exposure-signal SNPs (p<1e-5) entered the rsID-matched set; outcome panel lacks MAF<1% variants and low-frequency pQTL signals; posterior probabilities not interpretable |
| HFpEFmeta | GCST90274846 | TNFSF12 | HFpEFmeta | rs111641307 | 10 | 51775971 | 10:51275971-52275971 | 2353 | 612 | 594 | 1 | 0 | 0.974147064197111 | 0.0141299746743422 | 0.0112380613470287 | 0.0001626855369034 | 0.0003222142446146 | not_assessable_signal_not_covered | 0/1 exposure-signal SNPs (p<1e-5) entered the rsID-matched set; outcome panel lacks MAF<1% variants and low-frequency pQTL signals; posterior probabilities not interpretable |

| gene | gcst | drug_axis | outcome | n_iv_cis | n_iv_used | method | beta | se | p | OR | OR_95CI | mean_F | min_F | cis_lead_snp | clump_note | status | note |
|---|---|---|---|---|---|---|---|---|---|---|---|---|---|---|---|---|---|
| CCL2 | GCST90274821 | CCL2–CCR2 signalling axis | HFpEF_BBJ | 10 | 2 | IVW_FE | 0.0738289590610897 | 0.173535705421097 | 0.67051625199655 | 1.07662264319928 | 0.766-1.513 | 33.102451872832 | 32.8320635089776 | rs57174546 | Liberal clumping (r2<0.1, 1,000 kb): 10 -> 2 SNPs | analyzed | |
| CCL2 | GCST90274821 | CCL2–CCR2 signalling axis | HFpEFmeta | 10 | 0 | | | | | | | | | rs57174546 | Liberal clumping (r2<0.1, 1,000 kb): 10 -> 2 SNPs | analyzed | No usable IV after outcome harmonisation |
| CCL2 | GCST90274821 | CCL2–CCR2 signalling axis | HFrEFmeta | 10 | 0 | | | | | | | | | rs57174546 | Liberal clumping (r2<0.1, 1,000 kb): 10 -> 2 SNPs | analyzed | No usable IV after outcome harmonisation |
| CCR2 | | CCR2 (CCL2 receptor) | | | | | | | | | | | | | | panel_not_covered | Protein not covered by the pQTL panel; analysis not performed |
| CSF1 | GCST90274776 | CSF1–CSF1R signalling axis | HFpEF_BBJ | 83 | 3 | IVW_FE | 0.0010038692945093 | 0.0836766147211 | 0.990427999501554 | 1.00100437333994 | 0.850-1.179 | 121.757047605111 | 35.6865491625778 | rs34516879 | Liberal clumping (r2<0.1, 1,000 kb): 83 -> 5 SNPs | analyzed | |
| CSF1 | GCST90274776 | CSF1–CSF1R signalling axis | HFpEFmeta | 83 | 3 | IVW_FE | 0.0038236244471264 | 0.0417462389388547 | 0.92702215203711 | 1.00383094382496 | 0.925-1.089 | 121.757047605111 | 35.6865491625778 | rs34516879 | Liberal clumping (r2<0.1, 1,000 kb): 83 -> 5 SNPs | analyzed | |
| CSF1 | GCST90274776 | CSF1–CSF1R signalling axis | HFrEFmeta | 83 | 3 | IVW_FE | -0.0275162037727651 | 0.0442973652239476 | 0.534487636109864 | 0.972858918440888 | 0.892-1.061 | 121.757047605111 | 35.6865491625778 | rs34516879 | Liberal clumping (r2<0.1, 1,000 kb): 83 -> 5 SNPs | analyzed | |
| CSF1R | | CSF1R | | | | | | | | | | | | | | panel_not_covered | Protein not covered by the pQTL panel; analysis not performed |
| IL10 | GCST90274795 | IL10 signalling axis | HFpEF_BBJ | 20 | 1 | Wald_ratio | -1.52510040160643 | 0.761837543897664 | 0.0452986192466808 | 0.217599208458357 | 0.049-0.969 | 43.5075654576554 | 43.5075654576554 | rs74630871 | Liberal clumping (r2<0.1, 1,000 kb): 20 -> 2 SNPs | analyzed | |
| IL10 | GCST90274795 | IL10 signalling axis | HFpEFmeta | 20 | 1 | Wald_ratio | -0.339357429718876 | 0.146857186961457 | 0.0208439639410756 | 0.712227832194243 | 0.534-0.950 | 43.5075654576554 | 43.5075654576554 | rs74630871 | Liberal clumping (r2<0.1, 1,000 kb): 20 -> 2 SNPs | analyzed | |
| IL10 | GCST90274795 | IL10 signalling axis | HFrEFmeta | 20 | 1 | Wald_ratio | -0.181726907630522 | 0.141266863736613 | 0.198300500511261 | 0.833829021668581 | 0.632-1.100 | 43.5075654576554 | 43.5075654576554 | rs74630871 | Liberal clumping (r2<0.1, 1,000 kb): 20 -> 2 SNPs | analyzed | |
| IL15RA | GCST90274800 | IL15–IL15RA signalling axis | HFpEF_BBJ | 230 | 11 | IVW_FE | 0.0258787973638536 | 0.0311845391187697 | 0.406618020122199 | 1.02621656078311 | 0.965-1.091 | 195.238883413901 | 34.3804121189531 | rs41294197 | Liberal clumping (r2<0.1, 1,000 kb): 230 -> 19 SNPs | analyzed | |
| IL15RA | GCST90274800 | IL15–IL15RA signalling axis | HFpEFmeta | 230 | 10 | IVW_FE | -0.0259699540034863 | 0.015959398611539 | 0.103683711598753 | 0.974364364917255 | 0.944-1.005 | 209.613739615043 | 34.3804121189531 | rs41294197 | Liberal clumping (r2<0.1, 1,000 kb): 230 -> 19 SNPs | analyzed | |
| IL15RA | GCST90274800 | IL15–IL15RA signalling axis | HFrEFmeta | 230 | 10 | IVW_FE | 0.0407939016346846 | 0.0168138683525782 | 0.0152576235863856 | 1.04163740365524 | 1.008-1.077 | 209.613739615043 | 34.3804121189531 | rs41294197 | Liberal clumping (r2<0.1, 1,000 kb): 230 -> 19 SNPs | analyzed | |
| IL18 | GCST90274803 | IL18 signalling axis | HFpEF_BBJ | 84 | 1 | Wald_ratio | -0.107366771159875 | 0.179952636741317 | 0.550748390264441 | 0.898196180114982 | 0.631-1.278 | 66.0544443993671 | 66.0544443993671 | rs78054000 | Liberal clumping (r2<0.1, 1,000 kb): 84 -> 4 SNPs | analyzed | |
| IL18 | GCST90274803 | IL18 signalling axis | HFpEFmeta | 84 | 1 | Wald_ratio | -0.181034482758621 | 0.100462863905755 | 0.0715447760008401 | 0.834406585558823 | 0.685-1.016 | 66.0544443993671 | 66.0544443993671 | rs78054000 | Liberal clumping (r2<0.1, 1,000 kb): 84 -> 4 SNPs | analyzed | |
| IL18 | GCST90274803 | IL18 signalling axis | HFrEFmeta | 84 | 1 | Wald_ratio | 0.0885579937304075 | 0.104020545433954 | 0.394574411201761 | 1.09259761458467 | 0.891-1.340 | 66.0544443993671 | 66.0544443993671 | rs78054000 | Liberal clumping (r2<0.1, 1,000 kb): 84 -> 4 SNPs | analyzed | |
| IL1RL1 | | ST2 (IL33 receptor) | | | | | | | | | | | | | | panel_not_covered | Protein not covered by the pQTL panel; analysis not performed |
| IL33 | GCST90274812 | IL33–ST2 signalling axis | | 0 | 0 | | | | | | | | | | | no_cis_signal | No cis-region SNP (gene body +/-100 kb) met p<5e-08 and F>=10 |
| IL6 | GCST90274815 | IL6R signalling axis (tocilizumab class) | | 0 | 0 | | | | | | | | | | | no_cis_signal | No cis-region SNP (gene body +/-100 kb) met p<5e-08 and F>=10 |
| IL6R | | IL6R signalling axis (tocilizumab class) | | | | | | | | | | | | | | panel_not_covered | Protein not covered by the pQTL panel; analysis not performed |
| TNF | GCST90274839 | TNF signalling axis (etanercept context: ATTACH) | | 0 | 0 | | | | | | | | | | | no_cis_signal | No cis-region SNP (gene body +/-100 kb) met p<5e-08 and F>=10 |

| outcome | gene | gcst | drug_axis | lead_snp | lead_chr | lead_pos | window | n_exp_window | n_matched | n_snps | n_signal_window | n_signal_in_coloc | PP.H0 | PP.H1 | PP.H2 | PP.H3 | PP.H4 | conclusion | note |
|---|---|---|---|---|---|---|---|---|---|---|---|---|---|---|---|---|---|---|---|
| HFpEF_BBJ | CCL2 | GCST90274821 | CCL2–CCR2 signalling axis | rs57174546 | 17 | 32534983 | 17:32034983-33034983 | 4845 | 2711 | 2670 | 11 | 10 | 0.0001245752272151 | 0.0842856442420737 | 0.0013499341920616 | 0.913343398448075 | 0.0008964478905743 | not_supported | sdY estimated from MAF/varbeta; priors p1=p2=1e-4, p12=1e-5 |
| HFpEFmeta | CCL2 | GCST90274821 | CCL2–CCR2 signalling axis | rs57174546 | 17 | 32534983 | 17:32034983-33034983 | 4845 | 1887 | 1868 | 11 | 0 | 0.0145956251275128 | 0.919773031444938 | 0.0008553943470179 | 0.053893533789158 | 0.010882415291374 | not_assessable_signal_not_covered | 0/11 cis-signal SNPs (p<5e-8) entered the rsID-matched set; low-frequency variants absent from outcome panel; posterior probabilities not interpretable |
| HFpEF_BBJ | CSF1 | GCST90274776 | CSF1–CSF1R signalling axis | rs34516879 | 1 | 110510547 | 1:110010547-111010547 | 3872 | 1764 | 1703 | 154 | 115 | 8.11487700909922E-40 | 0.917420625783223 | 4.74196319146393E-41 | 0.0535808693178144 | 0.028998504898963 | not_supported | sdY estimated from MAF/varbeta; priors p1=p2=1e-4, p12=1e-5 |
| HFpEFmeta | CSF1 | GCST90274776 | CSF1–CSF1R signalling axis | rs34516879 | 1 | 110510547 | 1:110010547-111010547 | 3872 | 1450 | 1406 | 154 | 94 | 6.57458797694048E-40 | 0.742554601068441 | 2.24458916218547E-40 | 0.253507006435537 | 0.0039383924960268 | not_supported | sdY estimated from MAF/varbeta; priors p1=p2=1e-4, p12=1e-5 |
| HFpEF_BBJ | IL10 | GCST90274795 | IL10 signalling axis | rs74630871 | 1 | 206926898 | 1:206426898-207426898 | 3080 | 1361 | 1316 | 21 | 18 | 7.57392949880452E-06 | 0.834849803682972 | 2.84074498223263E-07 | 0.0311786513975612 | 0.133963686915469 | not_supported | sdY estimated from MAF/varbeta; priors p1=p2=1e-4, p12=1e-5 |
| HFpEFmeta | IL10 | GCST90274795 | IL10 signalling axis | rs74630871 | 1 | 206926898 | 1:206426898-207426898 | 3080 | 1086 | 1050 | 21 | 16 | 8.17438602191817E-06 | 0.898495295516492 | 1.72090905346194E-07 | 0.0188328695485353 | 0.0826634884580462 | not_supported | sdY estimated from MAF/varbeta; priors p1=p2=1e-4, p12=1e-5 |
| HFpEF_BBJ | IL15RA | GCST90274800 | IL15–IL15RA signalling axis | rs41294197 | 10 | 6014376 | 10:5514376-6514376 | 5713 | 3082 | 3046 | 287 | 201 | 4.88029131653761E-178 | 0.629638743891179 | 2.81253990368917E-178 | 0.36285691855083 | 0.0075043375580104 | not_supported | sdY estimated from MAF/varbeta; priors p1=p2=1e-4, p12=1e-5 |
| HFpEFmeta | IL15RA | GCST90274800 | IL15–IL15RA signalling axis | rs41294197 | 10 | 6014376 | 10:5514376-6514376 | 5713 | 2559 | 2533 | 287 | 187 | 7.04766390806351E-178 | 0.878538292742097 | 9.41587562134766E-179 | 0.117371076530492 | 0.0040906307274096 | not_supported | sdY estimated from MAF/varbeta; priors p1=p2=1e-4, p12=1e-5 |
| HFpEF_BBJ | IL18 | GCST90274803 | IL18 signalling axis | rs78054000 | 11 | 112031799 | 11:111531799-112531799 | 3433 | 1224 | 1203 | 149 | 93 | 1.95001508622473E-36 | 0.952839047203914 | 6.16248897280924E-38 | 0.0300948040759573 | 0.0170661487201235 | not_supported | sdY estimated from MAF/varbeta; priors p1=p2=1e-4, p12=1e-5 |
| HFpEFmeta | IL18 | GCST90274803 | IL18 signalling axis | rs78054000 | 11 | 112031799 | 11:111531799-112531799 | 3433 | 941 | 929 | 149 | 81 | 1.98622398794113E-36 | 0.970332130396931 | 2.95130822998193E-38 | 0.0144027926025107 | 0.0152650770005558 | not_supported | sdY estimated from MAF/varbeta; priors p1=p2=1e-4, p12=1e-5 |

| gcst | protein | outcome | n_iv | mr_beta | mr_se | mr_p | mr_OR_95CI | mr_FDR | mr_n_iv | mr_analyzed | significant | mr_direction | robust_direction_sign | robust_gene_matched | robust_direction | concordance |
|---|---|---|---|---|---|---|---|---|---|---|---|---|---|---|---|---|
| GCST90274759 | ADA | HFpEF_BBJ | 2 | | | | | | | FALSE | FALSE | | -1 | primary | down (myocardial down-regulation) | Not applicable (n_iv<3; panel-wide MR not performed) |
| GCST90274760 | ARTN | HFpEF_BBJ | 0 | | | | | | | FALSE | FALSE | | | | Not in direction-concordant set | Not applicable (n_iv<3; panel-wide MR not performed) |
| GCST90274761 | AXIN1 | HFpEF_BBJ | 0 | | | | | | | FALSE | FALSE | | | | Not in direction-concordant set | Not applicable (n_iv<3; panel-wide MR not performed) |
| GCST90274763 | CASP8 | HFpEF_BBJ | 0 | | | | | | | FALSE | FALSE | | 1 | primary | up (myocardial up-regulation) | Not applicable (n_iv<3; panel-wide MR not performed) |
| GCST90274764 | CCL11 | HFpEF_BBJ | 4 | 0.01447 | 0.132115878756704 | 0.9128 | 0.783-1.314 | 0.995 | 4 | TRUE | FALSE | Higher protein -> higher risk | | | Not in direction-concordant set | Not applicable (gene not in direction-concordant set) |
| GCST90274824 | CCL13 | HFpEF_BBJ | 5 | -0.03886 | 0.0540668029797864 | 0.4723 | 0.865-1.069 | 0.9423 | 5 | TRUE | FALSE | Higher protein -> lower risk | | | Not in direction-concordant set | Not applicable (gene not in direction-concordant set) |
| GCST90274765 | CCL19 | HFpEF_BBJ | 3 | 0.04247 | 0.0468605736460775 | 0.3647 | 0.952-1.144 | 0.9423 | 3 | TRUE | FALSE | Higher protein -> higher risk | | | Not in direction-concordant set | Not applicable (gene not in direction-concordant set) |
| GCST90274821 | CCL2 | HFpEF_BBJ | 4 | -0.1124 | 0.0582567775106963 | 0.05363 | 0.797-1.002 | 0.5542 | 4 | TRUE | FALSE | Higher protein -> lower risk | -1 | primary | down (myocardial down-regulation) | Opposite directions: lower myocardial transcript but higher protein nominally protective |
| GCST90274766 | CCL20 | HFpEF_BBJ | 2 | | | | | | | FALSE | FALSE | | | | Not in direction-concordant set | Not applicable (n_iv<3; panel-wide MR not performed) |
| GCST90274767 | CCL23 | HFpEF_BBJ | 3 | -0.01735 | 0.0379387609568294 | 0.6475 | 0.912-1.059 | 0.9423 | 3 | TRUE | FALSE | Higher protein -> lower risk | | | Not in direction-concordant set | Not applicable (gene not in direction-concordant set) |
| GCST90274768 | CCL25 | HFpEF_BBJ | 4 | -0.001218 | 0.0554875484372968 | 0.9825 | 0.896-1.114 | 0.995 | 4 | TRUE | FALSE | Higher protein -> lower risk | | | Not in direction-concordant set | Not applicable (gene not in direction-concordant set) |
| GCST90274769 | CCL28 | HFpEF_BBJ | 2 | | | | | | | FALSE | FALSE | | | | Not in direction-concordant set | Not applicable (n_iv<3; panel-wide MR not performed) |
| GCST90274825 | CCL3 | HFpEF_BBJ | 5 | 0.02905 | 0.0416391528608323 | 0.4854 | 0.949-1.117 | 0.9423 | 5 | TRUE | FALSE | Higher protein -> higher risk | | | Not in direction-concordant set | Not applicable (gene not in direction-concordant set) |
| GCST90274770 | CCL4 | HFpEF_BBJ | 1 | | | | | | | FALSE | FALSE | | | | Not in direction-concordant set | Not applicable (n_iv<3; panel-wide MR not performed) |
| GCST90274823 | CCL7 | HFpEF_BBJ | 4 | -0.01554 | 0.133457944273867 | 0.9073 | 0.758-1.279 | 0.995 | 4 | TRUE | FALSE | Higher protein -> lower risk | | | Not in direction-concordant set | Not applicable (gene not in direction-concordant set) |
| GCST90274822 | CCL8 | HFpEF_BBJ | 2 | | | | | | | FALSE | FALSE | | | | Not in direction-concordant set | Not applicable (n_iv<3; panel-wide MR not performed) |
| GCST90274771 | CD244 | HFpEF_BBJ | 4 | -0.004866 | 0.0736557352185454 | 0.9473 | 0.861-1.150 | 0.995 | 4 | TRUE | FALSE | Higher protein -> lower risk | | | Not in direction-concordant set | Not applicable (gene not in direction-concordant set) |
| GCST90274832 | CD274 | HFpEF_BBJ | 1 | | | | | | | FALSE | FALSE | | | | Not in direction-concordant set | Not applicable (n_iv<3; panel-wide MR not performed) |
| GCST90274772 | CD40LG | HFpEF_BBJ | 2 | | | | | | | FALSE | FALSE | | | | Not in direction-concordant set | Not applicable (n_iv<3; panel-wide MR not performed) |
| GCST90274773 | CD5 | HFpEF_BBJ | 3 | 0.1426 | 0.248945750851587 | 0.5669 | 0.708-1.879 | 0.9423 | 3 | TRUE | FALSE | Higher protein -> higher risk | | | Not in direction-concordant set | Not applicable (gene not in direction-concordant set) |
| GCST90274774 | CD6 | HFpEF_BBJ | 2 | | | | | | | FALSE | FALSE | | | | Not in direction-concordant set | Not applicable (n_iv<3; panel-wide MR not performed) |
| GCST90274775 | CDCP1 | HFpEF_BBJ | 5 | -0.1604 | 0.153157659369806 | 0.2951 | 0.631-1.150 | 0.9423 | 5 | TRUE | FALSE | Higher protein -> lower risk | | | Not in direction-concordant set | Not applicable (gene not in direction-concordant set) |
| GCST90274776 | CSF1 | HFpEF_BBJ | 1 | | | | | | | FALSE | FALSE | | -1 | primary | down (myocardial down-regulation) | Not applicable (n_iv<3; panel-wide MR not performed) |
| GCST90274777 | CST5 | HFpEF_BBJ | 7 | -0.03231 | 0.0297819713450054 | 0.278 | 0.913-1.026 | 0.9423 | 7 | TRUE | FALSE | Higher protein -> lower risk | | | Not in direction-concordant set | Not applicable (gene not in direction-concordant set) |
| GCST90274778 | CX3CL1 | HFpEF_BBJ | 3 | -0.5491 | 0.190546891580814 | 0.003954 | 0.397-0.839 | 0.1226 | 3 | TRUE | FALSE | Higher protein -> lower risk | | | Not in direction-concordant set | Not applicable (gene not in direction-concordant set) |
| GCST90274779 | CXCL1 | HFpEF_BBJ | 2 | | | | | | | FALSE | FALSE | | | | Not in direction-concordant set | Not applicable (n_iv<3; panel-wide MR not performed) |
| GCST90274780 | CXCL10 | HFpEF_BBJ | 1 | | | | | | | FALSE | FALSE | | | | Not in direction-concordant set | Not applicable (n_iv<3; panel-wide MR not performed) |
| GCST90274781 | CXCL11 | HFpEF_BBJ | 2 | | | | | | | FALSE | FALSE | | | | Not in direction-concordant set | Not applicable (n_iv<3; panel-wide MR not performed) |
| GCST90274782 | CXCL5 | HFpEF_BBJ | 5 | -0.01817 | 0.0677591703711863 | 0.7886 | 0.860-1.121 | 0.9779 | 5 | TRUE | FALSE | Higher protein -> lower risk | | | Not in direction-concordant set | Not applicable (gene not in direction-concordant set) |
| GCST90274783 | CXCL6 | HFpEF_BBJ | 2 | | | | | | | FALSE | FALSE | | | | Not in direction-concordant set | Not applicable (n_iv<3; panel-wide MR not performed) |
| GCST90274817 | CXCL8 | HFpEF_BBJ | 2 | | | | | | | FALSE | FALSE | | | | Not in direction-concordant set | Not applicable (n_iv<3; panel-wide MR not performed) |
| GCST90274784 | CXCL9 | HFpEF_BBJ | 1 | | | | | | | FALSE | FALSE | | 1 | primary | up (myocardial up-regulation) | Not applicable (n_iv<3; panel-wide MR not performed) |
| GCST90274785 | DNER | HFpEF_BBJ | 3 | -0.03904 | 0.0989969130739306 | 0.6933 | 0.792-1.168 | 0.9423 | 3 | TRUE | FALSE | Higher protein -> lower risk | | | Not in direction-concordant set | Not applicable (gene not in direction-concordant set) |
| GCST90274758 | EIF4EBP1 | HFpEF_BBJ | 2 | | | | | | | FALSE | FALSE | | -1 | primary | down (myocardial down-regulation) | Not applicable (n_iv<3; panel-wide MR not performed) |
| GCST90274787 | FGF19 | HFpEF_BBJ | 2 | | | | | | | FALSE | FALSE | | | | Not in direction-concordant set | Not applicable (n_iv<3; panel-wide MR not performed) |
| GCST90274788 | FGF21 | HFpEF_BBJ | 4 | -0.0588 | 0.0759388759914024 | 0.4387 | 0.812-1.094 | 0.9423 | 4 | TRUE | FALSE | Higher protein -> lower risk | | | Not in direction-concordant set | Not applicable (gene not in direction-concordant set) |
| GCST90274789 | FGF23 | HFpEF_BBJ | 2 | | | | | | | FALSE | FALSE | | | | Not in direction-concordant set | Not applicable (n_iv<3; panel-wide MR not performed) |
| GCST90274790 | FGF5 | HFpEF_BBJ | 3 | 0.102 | 0.0473076644931467 | 0.03115 | 1.009-1.215 | 0.4828 | 3 | TRUE | FALSE | Higher protein -> higher risk | | | Not in direction-concordant set | Not applicable (gene not in direction-concordant set) |
| GCST90274791 | FLT3LG | HFpEF_BBJ | 5 | -0.0428 | 0.0951130755067417 | 0.6527 | 0.795-1.154 | 0.9423 | 5 | TRUE | FALSE | Higher protein -> lower risk | | | Not in direction-concordant set | Not applicable (gene not in direction-concordant set) |
| GCST90274792 | GDNF | HFpEF_BBJ | 3 | 0.06439 | 0.14044957471296 | 0.6466 | 0.810-1.404 | 0.9423 | 3 | TRUE | FALSE | Higher protein -> higher risk | | | Not in direction-concordant set | Not applicable (gene not in direction-concordant set) |
| GCST90274793 | HGF | HFpEF_BBJ | 1 | | | | | | | FALSE | FALSE | | | | Not in direction-concordant set | Not applicable (n_iv<3; panel-wide MR not performed) |
| GCST90274794 | IFNG | HFpEF_BBJ | 0 | | | | | | | FALSE | FALSE | | | | Not in direction-concordant set | Not applicable (n_iv<3; panel-wide MR not performed) |
| GCST90274795 | IL10 | HFpEF_BBJ | 1 | | | | | | | FALSE | FALSE | | | | Not in direction-concordant set | Not applicable (n_iv<3; panel-wide MR not performed) |
| GCST90274796 | IL10RA | HFpEF_BBJ | 0 | | | | | | | FALSE | FALSE | | | | Not in direction-concordant set | Not applicable (n_iv<3; panel-wide MR not performed) |
| GCST90274797 | IL10RB | HFpEF_BBJ | 2 | | | | | | | FALSE | FALSE | | | | Not in direction-concordant set | Not applicable (n_iv<3; panel-wide MR not performed) |
| GCST90274798 | IL12B | HFpEF_BBJ | 10 | 0.03515 | 0.0596629319862032 | 0.5557 | 0.921-1.164 | 0.9423 | 10 | TRUE | FALSE | Higher protein -> higher risk | | | Not in direction-concordant set | Not applicable (gene not in direction-concordant set) |
| GCST90274799 | IL13 | HFpEF_BBJ | 1 | | | | | | | FALSE | FALSE | | | | Not in direction-concordant set | Not applicable (n_iv<3; panel-wide MR not performed) |
| GCST90274800 | IL15RA | HFpEF_BBJ | 1 | | | | | | | FALSE | FALSE | | -1 | primary | down (myocardial down-regulation) | Not applicable (n_iv<3; panel-wide MR not performed) |
| GCST90274801 | IL17A | HFpEF_BBJ | 0 | | | | | | | FALSE | FALSE | | | | Not in direction-concordant set | Not applicable (n_iv<3; panel-wide MR not performed) |
| GCST90274802 | IL17C | HFpEF_BBJ | 1 | | | | | | | FALSE | FALSE | | | | Not in direction-concordant set | Not applicable (n_iv<3; panel-wide MR not performed) |
| GCST90274803 | IL18 | HFpEF_BBJ | 2 | | | | | | | FALSE | FALSE | | | | Not in direction-concordant set | Not applicable (n_iv<3; panel-wide MR not performed) |
| GCST90274804 | IL18R1 | HFpEF_BBJ | 2 | | | | | | | FALSE | FALSE | | -1 | primary | down (myocardial down-regulation) | Not applicable (n_iv<3; panel-wide MR not performed) |
| GCST90274805 | IL1A | HFpEF_BBJ | 1 | | | | | | | FALSE | FALSE | | | | Not in direction-concordant set | Not applicable (n_iv<3; panel-wide MR not performed) |
| GCST90274806 | IL2 | HFpEF_BBJ | 0 | | | | | | | FALSE | FALSE | | | | Not in direction-concordant set | Not applicable (n_iv<3; panel-wide MR not performed) |
| GCST90274807 | IL20 | HFpEF_BBJ | 0 | | | | | | | FALSE | FALSE | | | | Not in direction-concordant set | Not applicable (n_iv<3; panel-wide MR not performed) |
| GCST90274808 | IL20RA | HFpEF_BBJ | 1 | | | | | | | FALSE | FALSE | | | | Not in direction-concordant set | Not applicable (n_iv<3; panel-wide MR not performed) |
| GCST90274809 | IL22RA1 | HFpEF_BBJ | 0 | | | | | | | FALSE | FALSE | | | | Not in direction-concordant set | Not applicable (n_iv<3; panel-wide MR not performed) |
| GCST90274810 | IL24 | HFpEF_BBJ | 0 | | | | | | | FALSE | FALSE | | | | Not in direction-concordant set | Not applicable (n_iv<3; panel-wide MR not performed) |
| GCST90274811 | IL2RB | HFpEF_BBJ | 0 | | | | | | | FALSE | FALSE | | | | Not in direction-concordant set | Not applicable (n_iv<3; panel-wide MR not performed) |
| GCST90274812 | IL33 | HFpEF_BBJ | 0 | | | | | | | FALSE | FALSE | | | | Not in direction-concordant set | Not applicable (n_iv<3; panel-wide MR not performed) |
| GCST90274813 | IL4 | HFpEF_BBJ | 0 | | | | | | | FALSE | FALSE | | | | Not in direction-concordant set | Not applicable (n_iv<3; panel-wide MR not performed) |
| GCST90274814 | IL5 | HFpEF_BBJ | 0 | | | | | | | FALSE | FALSE | | | | Not in direction-concordant set | Not applicable (n_iv<3; panel-wide MR not performed) |
| GCST90274815 | IL6 | HFpEF_BBJ | 1 | | | | | | | FALSE | FALSE | | | | Not in direction-concordant set | Not applicable (n_iv<3; panel-wide MR not performed) |
| GCST90274816 | IL7 | HFpEF_BBJ | 0 | | | | | | | FALSE | FALSE | | | | Not in direction-concordant set | Not applicable (n_iv<3; panel-wide MR not performed) |
| GCST90274833 | KITLG | HFpEF_BBJ | 9 | 0.0003966 | 0.0635395431331083 | 0.995 | 0.883-1.133 | 0.995 | 9 | TRUE | FALSE | Higher protein -> higher risk | | | Not in direction-concordant set | Not applicable (gene not in direction-concordant set) |
| GCST90274819 | LIF | HFpEF_BBJ | 0 | | | | | | | FALSE | FALSE | | | | Not in direction-concordant set | Not applicable (n_iv<3; panel-wide MR not performed) |
| GCST90274820 | LIFR | HFpEF_BBJ | 2 | | | | | | | FALSE | FALSE | | -1 | primary | down (myocardial down-regulation) | Not applicable (n_iv<3; panel-wide MR not performed) |
| GCST90274840 | LTA | HFpEF_BBJ | 3 | 0.02193 | 0.0428595751814339 | 0.6088 | 0.940-1.112 | 0.9423 | 3 | TRUE | FALSE | Higher protein -> higher risk | | | Not in direction-concordant set | Not applicable (gene not in direction-concordant set) |
| GCST90274826 | MMP1 | HFpEF_BBJ | 5 | -0.04152 | 0.120056869949092 | 0.7295 | 0.758-1.214 | 0.9423 | 5 | TRUE | FALSE | Higher protein -> lower risk | | | Not in direction-concordant set | Not applicable (gene not in direction-concordant set) |
| GCST90274827 | MMP10 | HFpEF_BBJ | 0 | | | | | | | FALSE | FALSE | | | | Not in direction-concordant set | Not applicable (n_iv<3; panel-wide MR not performed) |
| GCST90274762 | NGF | HFpEF_BBJ | 2 | | | | | | | FALSE | FALSE | | -1 | primary | down (myocardial down-regulation) | Not applicable (n_iv<3; panel-wide MR not performed) |
| GCST90274828 | NRTN | HFpEF_BBJ | 0 | | | | | | | FALSE | FALSE | | | | Not in direction-concordant set | Not applicable (n_iv<3; panel-wide MR not performed) |
| GCST90274829 | NTF3 | HFpEF_BBJ | 1 | | | | | | | FALSE | FALSE | | | | Not in direction-concordant set | Not applicable (n_iv<3; panel-wide MR not performed) |
| GCST90274831 | OSM | HFpEF_BBJ | 3 | -0.05761 | 0.11268017105086 | 0.6091 | 0.757-1.177 | 0.9423 | 3 | TRUE | FALSE | Higher protein -> lower risk | | | Not in direction-concordant set | Not applicable (gene not in direction-concordant set) |
| GCST90274847 | PLAU | HFpEF_BBJ | 5 | 0.0867 | 0.125350978991937 | 0.4892 | 0.853-1.394 | 0.9423 | 5 | TRUE | FALSE | Higher protein -> higher risk | | | Not in direction-concordant set | Not applicable (gene not in direction-concordant set) |
| GCST90274786 | S100A12 | HFpEF_BBJ | 2 | | | | | | | FALSE | FALSE | | | | Not in direction-concordant set | Not applicable (n_iv<3; panel-wide MR not performed) |
| GCST90274834 | SIRT2 | HFpEF_BBJ | 0 | | | | | | | FALSE | FALSE | | | | Not in direction-concordant set | Not applicable (n_iv<3; panel-wide MR not performed) |
| GCST90274835 | SLAMF1 | HFpEF_BBJ | 5 | 0.01197 | 0.0748118968493979 | 0.8728 | 0.874-1.172 | 0.995 | 5 | TRUE | FALSE | Higher protein -> higher risk | | | Not in direction-concordant set | Not applicable (gene not in direction-concordant set) |
| GCST90274837 | STAMBP | HFpEF_BBJ | 0 | | | | | | | FALSE | FALSE | | | | Not in direction-concordant set | Not applicable (n_iv<3; panel-wide MR not performed) |
| GCST90274836 | SULT1A1 | HFpEF_BBJ | 3 | 0.02546 | 0.0736263433495387 | 0.7295 | 0.888-1.185 | 0.9423 | 3 | TRUE | FALSE | Higher protein -> higher risk | | | Not in direction-concordant set | Not applicable (gene not in direction-concordant set) |

| gcst | protein | outcome | n_iv | mr_beta | mr_se | mr_p | mr_OR_95CI | mr_FDR | mr_n_iv | mr_analyzed | significant | mr_direction | robust_direction_sign | robust_gene_matched | robust_direction | concordance |
|---|---|---|---|---|---|---|---|---|---|---|---|---|---|---|---|---|
| GCST90274838 | TGFA | HFpEF_BBJ | 1 | | | | | | | FALSE | FALSE | | | | Not in direction-concordant set | Not applicable (n_iv<3; panel-wide MR not performed) |
| GCST90274818 | TGFB1 | HFpEF_BBJ | 0 | | | | | | | FALSE | FALSE | | | | Not in direction-concordant set | Not applicable (n_iv<3; panel-wide MR not performed) |
| GCST90274839 | TNF | HFpEF_BBJ | 0 | | | | | | | FALSE | FALSE | | | | Not in direction-concordant set | Not applicable (n_iv<3; panel-wide MR not performed) |
| GCST90274830 | TNFRSF11B | HFpEF_BBJ | 2 | | | | | | | FALSE | FALSE | | | | Not in direction-concordant set | Not applicable (n_iv<3; panel-wide MR not performed) |
| GCST90274841 | TNFRSF9 | HFpEF_BBJ | 2 | | | | | | | FALSE | FALSE | | | | Not in direction-concordant set | Not applicable (n_iv<3; panel-wide MR not performed) |
| GCST90274843 | TNFSF10 | HFpEF_BBJ | 4 | 0.07709 | 0.0778060888275128 | 0.3218 | 0.927-1.258 | 0.9423 | 4 | TRUE | FALSE | Higher protein -> higher risk | | | Not in direction-concordant set | Not applicable (gene not in direction-concordant set) |
| GCST90274844 | TNFSF11 | HFpEF_BBJ | 4 | 0.05654 | 0.0852126774151086 | 0.507 | 0.895-1.251 | 0.9423 | 4 | TRUE | FALSE | Higher protein -> higher risk | | | Not in direction-concordant set | Not applicable (gene not in direction-concordant set) |
| GCST90274846 | TNFSF12 | HFpEF_BBJ | 3 | -0.127 | 0.364015029709602 | 0.7272 | 0.432-1.798 | 0.9423 | 3 | TRUE | FALSE | Higher protein -> lower risk | | | Not in direction-concordant set | Not applicable (gene not in direction-concordant set) |
| GCST90274842 | TNFSF14 | HFpEF_BBJ | 1 | | | | | | | FALSE | FALSE | | | | Not in direction-concordant set | Not applicable (n_iv<3; panel-wide MR not performed) |
| GCST90274845 | TSLP | HFpEF_BBJ | 1 | | | | | | | FALSE | FALSE | | | | Not in direction-concordant set | Not applicable (n_iv<3; panel-wide MR not performed) |
| GCST90274848 | VEGFA | HFpEF_BBJ | 3 | 0.01917 | 0.0392137887632535 | 0.6249 | 0.944-1.101 | 0.9423 | 3 | TRUE | FALSE | Higher protein -> higher risk | | | Not in direction-concordant set | Not applicable (gene not in direction-concordant set) |
| GCST90274759 | ADA | HFpEFmeta | 1 | | | | | | | FALSE | FALSE | | -1 | primary | down (myocardial down-regulation) | Not applicable (n_iv<3; panel-wide MR not performed) |
| GCST90274760 | ARTN | HFpEFmeta | 0 | | | | | | | FALSE | FALSE | | | | Not in direction-concordant set | Not applicable (n_iv<3; panel-wide MR not performed) |
| GCST90274761 | AXIN1 | HFpEFmeta | 0 | | | | | | | FALSE | FALSE | | | | Not in direction-concordant set | Not applicable (n_iv<3; panel-wide MR not performed) |
| GCST90274763 | CASP8 | HFpEFmeta | 0 | | | | | | | FALSE | FALSE | | 1 | primary | up (myocardial up-regulation) | Not applicable (n_iv<3; panel-wide MR not performed) |
| GCST90274764 | CCL11 | HFpEFmeta | 3 | 0.05672 | 0.0755760245334167 | 0.4529 | 0.913-1.227 | 0.8411 | 3 | TRUE | FALSE | Higher protein -> higher risk | | | Not in direction-concordant set | Not applicable (gene not in direction-concordant set) |
| GCST90274824 | CCL13 | HFpEFmeta | 4 | -0.008209 | 0.0306673818433312 | 0.7889 | 0.934-1.053 | 0.8718 | 4 | TRUE | FALSE | Higher protein -> lower risk | | | Not in direction-concordant set | Not applicable (gene not in direction-concordant set) |
| GCST90274765 | CCL19 | HFpEFmeta | 3 | 0.006551 | 0.032087951155851 | 0.8382 | 0.945-1.072 | 0.8718 | 3 | TRUE | FALSE | Higher protein -> higher risk | | | Not in direction-concordant set | Not applicable (gene not in direction-concordant set) |
| GCST90274821 | CCL2 | HFpEFmeta | 3 | -0.02151 | 0.034706912711895 | 0.5354 | 0.914-1.048 | 0.8549 | 3 | TRUE | FALSE | Higher protein -> lower risk | -1 | primary | down (myocardial down-regulation) | Opposite directions: lower myocardial transcript but higher protein nominally protective |
| GCST90274766 | CCL20 | HFpEFmeta | 2 | | | | | | | FALSE | FALSE | | | | Not in direction-concordant set | Not applicable (n_iv<3; panel-wide MR not performed) |
| GCST90274767 | CCL23 | HFpEFmeta | 3 | 0.008533 | 0.022940212661319 | 0.7099 | 0.964-1.055 | 0.8718 | 3 | TRUE | FALSE | Higher protein -> higher risk | | | Not in direction-concordant set | Not applicable (gene not in direction-concordant set) |
| GCST90274768 | CCL25 | HFpEFmeta | 4 | -0.02191 | 0.0280454449433094 | 0.4346 | 0.926-1.034 | 0.8411 | 4 | TRUE | FALSE | Higher protein -> lower risk | | | Not in direction-concordant set | Not applicable (gene not in direction-concordant set) |
| GCST90274769 | CCL28 | HFpEFmeta | 0 | | | | | | | FALSE | FALSE | | | | Not in direction-concordant set | Not applicable (n_iv<3; panel-wide MR not performed) |
| GCST90274825 | CCL3 | HFpEFmeta | 4 | 0.0271 | 0.0238367471447399 | 0.2557 | 0.981-1.077 | 0.6946 | 4 | TRUE | FALSE | Higher protein -> higher risk | | | Not in direction-concordant set | Not applicable (gene not in direction-concordant set) |
| GCST90274770 | CCL4 | HFpEFmeta | 1 | | | | | | | FALSE | FALSE | | | | Not in direction-concordant set | Not applicable (n_iv<3; panel-wide MR not performed) |
| GCST90274823 | CCL7 | HFpEFmeta | 3 | -0.01421 | 0.0696031540820569 | 0.8382 | 0.860-1.130 | 0.8718 | 3 | TRUE | FALSE | Higher protein -> lower risk | | | Not in direction-concordant set | Not applicable (gene not in direction-concordant set) |
| GCST90274822 | CCL8 | HFpEFmeta | 2 | | | | | | | FALSE | FALSE | | | | Not in direction-concordant set | Not applicable (n_iv<3; panel-wide MR not performed) |
| GCST90274771 | CD244 | HFpEFmeta | 3 | -0.03338 | 0.0622530306509091 | 0.5919 | 0.856-1.093 | 0.8549 | 3 | TRUE | FALSE | Higher protein -> lower risk | | | Not in direction-concordant set | Not applicable (gene not in direction-concordant set) |
| GCST90274832 | CD274 | HFpEFmeta | 1 | | | | | | | FALSE | FALSE | | | | Not in direction-concordant set | Not applicable (n_iv<3; panel-wide MR not performed) |
| GCST90274772 | CD40LG | HFpEFmeta | 2 | | | | | | | FALSE | FALSE | | | | Not in direction-concordant set | Not applicable (n_iv<3; panel-wide MR not performed) |
| GCST90274773 | CD5 | HFpEFmeta | 2 | | | | | | | FALSE | FALSE | | | | Not in direction-concordant set | Not applicable (n_iv<3; panel-wide MR not performed) |
| GCST90274774 | CD6 | HFpEFmeta | 2 | | | | | | | FALSE | FALSE | | | | Not in direction-concordant set | Not applicable (n_iv<3; panel-wide MR not performed) |
| GCST90274775 | CDCP1 | HFpEFmeta | 5 | -0.02118 | 0.0628369577356502 | 0.7361 | 0.866-1.107 | 0.8718 | 5 | TRUE | FALSE | Higher protein -> lower risk | | | Not in direction-concordant set | Not applicable (gene not in direction-concordant set) |
| GCST90274776 | CSF1 | HFpEFmeta | 1 | | | | | | | FALSE | FALSE | | -1 | primary | down (myocardial down-regulation) | Not applicable (n_iv<3; panel-wide MR not performed) |
| GCST90274777 | CST5 | HFpEFmeta | 5 | 0.04718 | 0.0435743053024351 | 0.2789 | 0.962-1.142 | 0.6946 | 5 | TRUE | FALSE | Higher protein -> higher risk | | | Not in direction-concordant set | Not applicable (gene not in direction-concordant set) |
| GCST90274778 | CX3CL1 | HFpEFmeta | 3 | -0.2029 | 0.0871064514135844 | 0.01987 | 0.688-0.968 | 0.3781 | 3 | TRUE | FALSE | Higher protein -> lower risk | | | Not in direction-concordant set | Not applicable (gene not in direction-concordant set) |
| GCST90274779 | CXCL1 | HFpEFmeta | 2 | | | | | | | FALSE | FALSE | | | | Not in direction-concordant set | Not applicable (n_iv<3; panel-wide MR not performed) |
| GCST90274780 | CXCL10 | HFpEFmeta | 1 | | | | | | | FALSE | FALSE | | | | Not in direction-concordant set | Not applicable (n_iv<3; panel-wide MR not performed) |
| GCST90274781 | CXCL11 | HFpEFmeta | 2 | | | | | | | FALSE | FALSE | | | | Not in direction-concordant set | Not applicable (n_iv<3; panel-wide MR not performed) |
| GCST90274782 | CXCL5 | HFpEFmeta | 3 | 0.04482 | 0.028250716857493 | 0.1126 | 0.990-1.105 | 0.6888 | 3 | TRUE | FALSE | Higher protein -> higher risk | | | Not in direction-concordant set | Not applicable (gene not in direction-concordant set) |
| GCST90274783 | CXCL6 | HFpEFmeta | 1 | | | | | | | FALSE | FALSE | | | | Not in direction-concordant set | Not applicable (n_iv<3; panel-wide MR not performed) |
| GCST90274817 | CXCL8 | HFpEFmeta | 2 | | | | | | | FALSE | FALSE | | | | Not in direction-concordant set | Not applicable (n_iv<3; panel-wide MR not performed) |
| GCST90274784 | CXCL9 | HFpEFmeta | 1 | | | | | | | FALSE | FALSE | | 1 | primary | up (myocardial up-regulation) | Not applicable (n_iv<3; panel-wide MR not performed) |
| GCST90274785 | DNER | HFpEFmeta | 0 | | | | | | | FALSE | FALSE | | | | Not in direction-concordant set | Not applicable (n_iv<3; panel-wide MR not performed) |
| GCST90274758 | EIF4EBP1 | HFpEFmeta | 2 | | | | | | | FALSE | FALSE | | -1 | primary | down (myocardial down-regulation) | Not applicable (n_iv<3; panel-wide MR not performed) |
| GCST90274787 | FGF19 | HFpEFmeta | 2 | | | | | | | FALSE | FALSE | | | | Not in direction-concordant set | Not applicable (n_iv<3; panel-wide MR not performed) |
| GCST90274788 | FGF21 | HFpEFmeta | 3 | -0.05294 | 0.0507088954151816 | 0.2965 | 0.859-1.048 | 0.6946 | 3 | TRUE | FALSE | Higher protein -> lower risk | | | Not in direction-concordant set | Not applicable (gene not in direction-concordant set) |
| GCST90274789 | FGF23 | HFpEFmeta | 1 | | | | | | | FALSE | FALSE | | | | Not in direction-concordant set | Not applicable (n_iv<3; panel-wide MR not performed) |
| GCST90274790 | FGF5 | HFpEFmeta | 3 | 0.04962 | 0.0352282058021568 | 0.159 | 0.981-1.126 | 0.6888 | 3 | TRUE | FALSE | Higher protein -> higher risk | | | Not in direction-concordant set | Not applicable (gene not in direction-concordant set) |
| GCST90274791 | FLT3LG | HFpEFmeta | 3 | -0.07733 | 0.0597767125909916 | 0.1958 | 0.823-1.041 | 0.6946 | 3 | TRUE | FALSE | Higher protein -> lower risk | | | Not in direction-concordant set | Not applicable (gene not in direction-concordant set) |
| GCST90274792 | GDNF | HFpEFmeta | 2 | | | | | | | FALSE | FALSE | | | | Not in direction-concordant set | Not applicable (n_iv<3; panel-wide MR not performed) |
| GCST90274793 | HGF | HFpEFmeta | 1 | | | | | | | FALSE | FALSE | | | | Not in direction-concordant set | Not applicable (n_iv<3; panel-wide MR not performed) |
| GCST90274794 | IFNG | HFpEFmeta | 0 | | | | | | | FALSE | FALSE | | | | Not in direction-concordant set | Not applicable (n_iv<3; panel-wide MR not performed) |
| GCST90274795 | IL10 | HFpEFmeta | 1 | | | | | | | FALSE | FALSE | | | | Not in direction-concordant set | Not applicable (n_iv<3; panel-wide MR not performed) |
| GCST90274796 | IL10RA | HFpEFmeta | 0 | | | | | | | FALSE | FALSE | | | | Not in direction-concordant set | Not applicable (n_iv<3; panel-wide MR not performed) |
| GCST90274797 | IL10RB | HFpEFmeta | 2 | | | | | | | FALSE | FALSE | | | | Not in direction-concordant set | Not applicable (n_iv<3; panel-wide MR not performed) |
| GCST90274798 | IL12B | HFpEFmeta | 8 | -0.03076 | 0.0210307040617854 | 0.1436 | 0.931-1.011 | 0.6888 | 8 | TRUE | FALSE | Higher protein -> lower risk | | | Not in direction-concordant set | Not applicable (gene not in direction-concordant set) |
| GCST90274799 | IL13 | HFpEFmeta | 1 | | | | | | | FALSE | FALSE | | | | Not in direction-concordant set | Not applicable (n_iv<3; panel-wide MR not performed) |
| GCST90274800 | IL15RA | HFpEFmeta | 1 | | | | | | | FALSE | FALSE | | -1 | primary | down (myocardial down-regulation) | Not applicable (n_iv<3; panel-wide MR not performed) |
| GCST90274801 | IL17A | HFpEFmeta | 0 | | | | | | | FALSE | FALSE | | | | Not in direction-concordant set | Not applicable (n_iv<3; panel-wide MR not performed) |
| GCST90274802 | IL17C | HFpEFmeta | 1 | | | | | | | FALSE | FALSE | | | | Not in direction-concordant set | Not applicable (n_iv<3; panel-wide MR not performed) |
| GCST90274803 | IL18 | HFpEFmeta | 1 | | | | | | | FALSE | FALSE | | | | Not in direction-concordant set | Not applicable (n_iv<3; panel-wide MR not performed) |
| GCST90274804 | IL18R1 | HFpEFmeta | 2 | | | | | | | FALSE | FALSE | | -1 | primary | down (myocardial down-regulation) | Not applicable (n_iv<3; panel-wide MR not performed) |
| GCST90274805 | IL1A | HFpEFmeta | 1 | | | | | | | FALSE | FALSE | | | | Not in direction-concordant set | Not applicable (n_iv<3; panel-wide MR not performed) |
| GCST90274806 | IL2 | HFpEFmeta | 0 | | | | | | | FALSE | FALSE | | | | Not in direction-concordant set | Not applicable (n_iv<3; panel-wide MR not performed) |
| GCST90274807 | IL20 | HFpEFmeta | 0 | | | | | | | FALSE | FALSE | | | | Not in direction-concordant set | Not applicable (n_iv<3; panel-wide MR not performed) |
| GCST90274808 | IL20RA | HFpEFmeta | 1 | | | | | | | FALSE | FALSE | | | | Not in direction-concordant set | Not applicable (n_iv<3; panel-wide MR not performed) |
| GCST90274809 | IL22RA1 | HFpEFmeta | 0 | | | | | | | FALSE | FALSE | | | | Not in direction-concordant set | Not applicable (n_iv<3; panel-wide MR not performed) |
| GCST90274810 | IL24 | HFpEFmeta | 0 | | | | | | | FALSE | FALSE | | | | Not in direction-concordant set | Not applicable (n_iv<3; panel-wide MR not performed) |
| GCST90274811 | IL2RB | HFpEFmeta | 0 | | | | | | | FALSE | FALSE | | | | Not in direction-concordant set | Not applicable (n_iv<3; panel-wide MR not performed) |
| GCST90274812 | IL33 | HFpEFmeta | 0 | | | | | | | FALSE | FALSE | | | | Not in direction-concordant set | Not applicable (n_iv<3; panel-wide MR not performed) |
| GCST90274813 | IL4 | HFpEFmeta | 0 | | | | | | | FALSE | FALSE | | | | Not in direction-concordant set | Not applicable (n_iv<3; panel-wide MR not performed) |
| GCST90274814 | IL5 | HFpEFmeta | 0 | | | | | | | FALSE | FALSE | | | | Not in direction-concordant set | Not applicable (n_iv<3; panel-wide MR not performed) |
| GCST90274815 | IL6 | HFpEFmeta | 1 | | | | | | | FALSE | FALSE | | | | Not in direction-concordant set | Not applicable (n_iv<3; panel-wide MR not performed) |
| GCST90274816 | IL7 | HFpEFmeta | 0 | | | | | | | FALSE | FALSE | | | | Not in direction-concordant set | Not applicable (n_iv<3; panel-wide MR not performed) |
| GCST90274833 | KITLG | HFpEFmeta | 8 | -0.02729 | 0.041075041539329 | 0.5065 | 0.898-1.055 | 0.8549 | 8 | TRUE | FALSE | Higher protein -> lower risk | | | Not in direction-concordant set | Not applicable (gene not in direction-concordant set) |
| GCST90274819 | LIF | HFpEFmeta | 0 | | | | | | | FALSE | FALSE | | | | Not in direction-concordant set | Not applicable (n_iv<3; panel-wide MR not performed) |
| GCST90274820 | LIFR | HFpEFmeta | 1 | | | | | | | FALSE | FALSE | | -1 | primary | down (myocardial down-regulation) | Not applicable (n_iv<3; panel-wide MR not performed) |
| GCST90274840 | LTA | HFpEFmeta | 2 | | | | | | | FALSE | FALSE | | | | Not in direction-concordant set | Not applicable (n_iv<3; panel-wide MR not performed) |
| GCST90274826 | MMP1 | HFpEFmeta | 4 | -0.01655 | 0.058601959120109 | 0.7776 | 0.877-1.103 | 0.8718 | 4 | TRUE | FALSE | Higher protein -> lower risk | | | Not in direction-concordant set | Not applicable (gene not in direction-concordant set) |

| gcst | protein | outcome | n_iv | mr_beta | mr_se | mr_p | mr_OR_95CI | mr_FDR | mr_n_iv | mr_analyzed | significant | mr_direction | robust_direction_sign | robust_gene_matched | robust_direction | concordance |
|---|---|---|---|---|---|---|---|---|---|---|---|---|---|---|---|---|
| GCST90274827 | MMP10 | HFpEFmeta | 0 | | | | | | | FALSE | FALSE | | | | Not in direction-concordant set | Not applicable (n_iv<3; panel-wide MR not performed) |
| GCST90274762 | NGF | HFpEFmeta | 0 | | | | | | | FALSE | FALSE | | -1 | primary | down (myocardial down-regulation) | Not applicable (n_iv<3; panel-wide MR not performed) |
| GCST90274828 | NRTN | HFpEFmeta | 0 | | | | | | | FALSE | FALSE | | | | Not in direction-concordant set | Not applicable (n_iv<3; panel-wide MR not performed) |
| GCST90274829 | NTF3 | HFpEFmeta | 1 | | | | | | | FALSE | FALSE | | | | Not in direction-concordant set | Not applicable (n_iv<3; panel-wide MR not performed) |
| GCST90274831 | OSM | HFpEFmeta | 3 | -0.01466 | 0.0584168553334923 | 0.8019 | 0.879-1.105 | 0.8718 | 3 | TRUE | FALSE | Higher protein -> lower risk | | | Not in direction-concordant set | Not applicable (gene not in direction-concordant set) |
| GCST90274847 | PLAU | HFpEFmeta | 4 | -0.03501 | 0.0640697861362261 | 0.5848 | 0.852-1.095 | 0.8549 | 4 | TRUE | FALSE | Higher protein -> lower risk | | | Not in direction-concordant set | Not applicable (gene not in direction-concordant set) |
| GCST90274786 | S100A12 | HFpEFmeta | 2 | | | | | | | FALSE | FALSE | | | | Not in direction-concordant set | Not applicable (n_iv<3; panel-wide MR not performed) |
| GCST90274834 | SIRT2 | HFpEFmeta | 0 | | | | | | | FALSE | FALSE | | | | Not in direction-concordant set | Not applicable (n_iv<3; panel-wide MR not performed) |
| GCST90274835 | SLAMF1 | HFpEFmeta | 4 | -0.05244 | 0.0499411387043207 | 0.2937 | 0.860-1.046 | 0.6946 | 4 | TRUE | FALSE | Higher protein -> lower risk | | | Not in direction-concordant set | Not applicable (gene not in direction-concordant set) |
| GCST90274837 | STAMBP | HFpEFmeta | 0 | | | | | | | FALSE | FALSE | | | | Not in direction-concordant set | Not applicable (n_iv<3; panel-wide MR not performed) |
| GCST90274836 | SULT1A1 | HFpEFmeta | 3 | -0.09288 | 0.047512691832777 | 0.0506 | 0.830-1.000 | 0.4385 | 3 | TRUE | FALSE | Higher protein -> lower risk | | | Not in direction-concordant set | Not applicable (gene not in direction-concordant set) |
| GCST90274838 | TGFA | HFpEFmeta | 1 | | | | | | | FALSE | FALSE | | | | Not in direction-concordant set | Not applicable (n_iv<3; panel-wide MR not performed) |
| GCST90274818 | TGFB1 | HFpEFmeta | 0 | | | | | | | FALSE | FALSE | | | | Not in direction-concordant set | Not applicable (n_iv<3; panel-wide MR not performed) |
| GCST90274839 | TNF | HFpEFmeta | 0 | | | | | | | FALSE | FALSE | | | | Not in direction-concordant set | Not applicable (n_iv<3; panel-wide MR not performed) |
| GCST90274830 | TNFRSF11B | HFpEFmeta | 1 | | | | | | | FALSE | FALSE | | | | Not in direction-concordant set | Not applicable (n_iv<3; panel-wide MR not performed) |
| GCST90274841 | TNFRSF9 | HFpEFmeta | 2 | | | | | | | FALSE | FALSE | | | | Not in direction-concordant set | Not applicable (n_iv<3; panel-wide MR not performed) |
| GCST90274843 | TNFSF10 | HFpEFmeta | 3 | 0.007173 | 0.114456674434647 | 0.95 | 0.805-1.260 | 0.95 | 3 | TRUE | FALSE | Higher protein -> higher risk | | | Not in direction-concordant set | Not applicable (gene not in direction-concordant set) |
| GCST90274844 | TNFSF11 | HFpEFmeta | 3 | -0.09143 | 0.0418979923329812 | 0.02909 | 0.841-0.991 | 0.3781 | 3 | TRUE | FALSE | Higher protein -> lower risk | | | Not in direction-concordant set | Not applicable (gene not in direction-concordant set) |
| GCST90274846 | TNFSF12 | HFpEFmeta | 3 | -0.1275 | 0.128372469969314 | 0.3206 | 0.684-1.132 | 0.6946 | 3 | TRUE | FALSE | Higher protein -> lower risk | | | Not in direction-concordant set | Not applicable (gene not in direction-concordant set) |
| GCST90274842 | TNFSF14 | HFpEFmeta | 1 | | | | | | | FALSE | FALSE | | | | Not in direction-concordant set | Not applicable (n_iv<3; panel-wide MR not performed) |
| GCST90274845 | TSLP | HFpEFmeta | 0 | | | | | | | FALSE | FALSE | | | | Not in direction-concordant set | Not applicable (n_iv<3; panel-wide MR not performed) |
| GCST90274848 | VEGFA | HFpEFmeta | 1 | | | | | | | FALSE | FALSE | | | | Not in direction-concordant set | Not applicable (n_iv<3; panel-wide MR not performed) |
| GCST90274759 | ADA | HFrEFmeta | 1 | | | | | | | FALSE | FALSE | | -1 | primary | down (myocardial down-regulation) | Not applicable (n_iv<3; panel-wide MR not performed) |
| GCST90274760 | ARTN | HFrEFmeta | 0 | | | | | | | FALSE | FALSE | | | | Not in direction-concordant set | Not applicable (n_iv<3; panel-wide MR not performed) |
| GCST90274761 | AXIN1 | HFrEFmeta | 0 | | | | | | | FALSE | FALSE | | | | Not in direction-concordant set | Not applicable (n_iv<3; panel-wide MR not performed) |
| GCST90274763 | CASP8 | HFrEFmeta | 0 | | | | | | | FALSE | FALSE | | 1 | primary | up (myocardial up-regulation) | Not applicable (n_iv<3; panel-wide MR not performed) |
| GCST90274764 | CCL11 | HFrEFmeta | 3 | 0.08619 | 0.0790551068023044 | 0.2756 | 0.934-1.273 | 0.7865 | 3 | TRUE | FALSE | Higher protein -> higher risk | | | Not in direction-concordant set | Not applicable (gene not in direction-concordant set) |
| GCST90274824 | CCL13 | HFrEFmeta | 4 | 0.06544 | 0.032727682551757 | 0.04554 | 1.001-1.138 | 0.3947 | 4 | TRUE | FALSE | Higher protein -> higher risk | | | Not in direction-concordant set | Not applicable (gene not in direction-concordant set) |
| GCST90274765 | CCL19 | HFrEFmeta | 3 | 0.01455 | 0.064686230862284 | 0.822 | 0.894-1.152 | 0.9434 | 3 | TRUE | FALSE | Higher protein -> higher risk | | | Not in direction-concordant set | Not applicable (gene not in direction-concordant set) |
| GCST90274821 | CCL2 | HFrEFmeta | 3 | -0.004855 | 0.0415854956640195 | 0.9071 | 0.917-1.080 | 0.9434 | 3 | TRUE | FALSE | Higher protein -> lower risk | -1 | primary | down (myocardial down-regulation) | Opposite directions: lower myocardial transcript but higher protein nominally protective |
| GCST90274766 | CCL20 | HFrEFmeta | 2 | | | | | | | FALSE | FALSE | | | | Not in direction-concordant set | Not applicable (n_iv<3; panel-wide MR not performed) |
| GCST90274767 | CCL23 | HFrEFmeta | 3 | -0.001008 | 0.0240806066925839 | 0.9666 | 0.953-1.047 | 0.9666 | 3 | TRUE | FALSE | Higher protein -> lower risk | | | Not in direction-concordant set | Not applicable (gene not in direction-concordant set) |
| GCST90274768 | CCL25 | HFrEFmeta | 4 | -0.03915 | 0.0380836788340458 | 0.304 | 0.892-1.036 | 0.7865 | 4 | TRUE | FALSE | Higher protein -> lower risk | | | Not in direction-concordant set | Not applicable (gene not in direction-concordant set) |
| GCST90274769 | CCL28 | HFrEFmeta | 0 | | | | | | | FALSE | FALSE | | | | Not in direction-concordant set | Not applicable (n_iv<3; panel-wide MR not performed) |
| GCST90274825 | CCL3 | HFrEFmeta | 4 | 0.05868 | 0.0256487955961765 | 0.02214 | 1.008-1.115 | 0.3947 | 4 | TRUE | FALSE | Higher protein -> higher risk | | | Not in direction-concordant set | Not applicable (gene not in direction-concordant set) |
| GCST90274770 | CCL4 | HFrEFmeta | 1 | | | | | | | FALSE | FALSE | | | | Not in direction-concordant set | Not applicable (n_iv<3; panel-wide MR not performed) |
| GCST90274823 | CCL7 | HFrEFmeta | 3 | -0.06166 | 0.0722258098069704 | 0.3932 | 0.816-1.083 | 0.7865 | 3 | TRUE | FALSE | Higher protein -> lower risk | | | Not in direction-concordant set | Not applicable (gene not in direction-concordant set) |
| GCST90274822 | CCL8 | HFrEFmeta | 2 | | | | | | | FALSE | FALSE | | | | Not in direction-concordant set | Not applicable (n_iv<3; panel-wide MR not performed) |
| GCST90274771 | CD244 | HFrEFmeta | 3 | 0.07804 | 0.0422463383305536 | 0.06471 | 0.995-1.174 | 0.4206 | 3 | TRUE | FALSE | Higher protein -> higher risk | | | Not in direction-concordant set | Not applicable (gene not in direction-concordant set) |
| GCST90274832 | CD274 | HFrEFmeta | 1 | | | | | | | FALSE | FALSE | | | | Not in direction-concordant set | Not applicable (n_iv<3; panel-wide MR not performed) |
| GCST90274772 | CD40LG | HFrEFmeta | 2 | | | | | | | FALSE | FALSE | | | | Not in direction-concordant set | Not applicable (n_iv<3; panel-wide MR not performed) |
| GCST90274773 | CD5 | HFrEFmeta | 2 | | | | | | | FALSE | FALSE | | | | Not in direction-concordant set | Not applicable (n_iv<3; panel-wide MR not performed) |
| GCST90274774 | CD6 | HFrEFmeta | 2 | | | | | | | FALSE | FALSE | | | | Not in direction-concordant set | Not applicable (n_iv<3; panel-wide MR not performed) |
| GCST90274775 | CDCP1 | HFrEFmeta | 5 | 0.01676 | 0.0332639676527236 | 0.6144 | 0.953-1.085 | 0.9434 | 5 | TRUE | FALSE | Higher protein -> higher risk | | | Not in direction-concordant set | Not applicable (gene not in direction-concordant set) |
| GCST90274776 | CSF1 | HFrEFmeta | 1 | | | | | | | FALSE | FALSE | | -1 | primary | down (myocardial down-regulation) | Not applicable (n_iv<3; panel-wide MR not performed) |
| GCST90274777 | CST5 | HFrEFmeta | 5 | 0.06418 | 0.0497438381735336 | 0.197 | 0.967-1.175 | 0.7865 | 5 | TRUE | FALSE | Higher protein -> higher risk | | | Not in direction-concordant set | Not applicable (gene not in direction-concordant set) |
| GCST90274778 | CX3CL1 | HFrEFmeta | 3 | -0.2088 | 0.194647342235482 | 0.2835 | 0.554-1.189 | 0.7865 | 3 | TRUE | FALSE | Higher protein -> lower risk | | | Not in direction-concordant set | Not applicable (gene not in direction-concordant set) |
| GCST90274779 | CXCL1 | HFrEFmeta | 2 | | | | | | | FALSE | FALSE | | | | Not in direction-concordant set | Not applicable (n_iv<3; panel-wide MR not performed) |
| GCST90274780 | CXCL10 | HFrEFmeta | 1 | | | | | | | FALSE | FALSE | | | | Not in direction-concordant set | Not applicable (n_iv<3; panel-wide MR not performed) |
| GCST90274781 | CXCL11 | HFrEFmeta | 2 | | | | | | | FALSE | FALSE | | | | Not in direction-concordant set | Not applicable (n_iv<3; panel-wide MR not performed) |
| GCST90274782 | CXCL5 | HFrEFmeta | 3 | -0.004106 | 0.0290830268870669 | 0.8877 | 0.941-1.054 | 0.9434 | 3 | TRUE | FALSE | Higher protein -> lower risk | | | Not in direction-concordant set | Not applicable (gene not in direction-concordant set) |
| GCST90274783 | CXCL6 | HFrEFmeta | 1 | | | | | | | FALSE | FALSE | | | | Not in direction-concordant set | Not applicable (n_iv<3; panel-wide MR not performed) |
| GCST90274817 | CXCL8 | HFrEFmeta | 2 | | | | | | | FALSE | FALSE | | | | Not in direction-concordant set | Not applicable (n_iv<3; panel-wide MR not performed) |
| GCST90274784 | CXCL9 | HFrEFmeta | 1 | | | | | | | FALSE | FALSE | | 1 | primary | up (myocardial up-regulation) | Not applicable (n_iv<3; panel-wide MR not performed) |
| GCST90274785 | DNER | HFrEFmeta | 0 | | | | | | | FALSE | FALSE | | | | Not in direction-concordant set | Not applicable (n_iv<3; panel-wide MR not performed) |
| GCST90274758 | EIF4EBP1 | HFrEFmeta | 2 | | | | | | | FALSE | FALSE | | -1 | primary | down (myocardial down-regulation) | Not applicable (n_iv<3; panel-wide MR not performed) |
| GCST90274787 | FGF19 | HFrEFmeta | 2 | | | | | | | FALSE | FALSE | | | | Not in direction-concordant set | Not applicable (n_iv<3; panel-wide MR not performed) |
| GCST90274788 | FGF21 | HFrEFmeta | 3 | -0.01415 | 0.0540459232229899 | 0.7934 | 0.887-1.096 | 0.9434 | 3 | TRUE | FALSE | Higher protein -> lower risk | | | Not in direction-concordant set | Not applicable (gene not in direction-concordant set) |
| GCST90274789 | FGF23 | HFrEFmeta | 1 | | | | | | | FALSE | FALSE | | | | Not in direction-concordant set | Not applicable (n_iv<3; panel-wide MR not performed) |
| GCST90274790 | FGF5 | HFrEFmeta | 3 | 0.04666 | 0.0217355813476943 | 0.03181 | 1.004-1.093 | 0.3947 | 3 | TRUE | FALSE | Higher protein -> higher risk | | | Not in direction-concordant set | Not applicable (gene not in direction-concordant set) |
| GCST90274791 | FLT3LG | HFrEFmeta | 3 | 0.01667 | 0.10447459757659 | 0.8732 | 0.829-1.248 | 0.9434 | 3 | TRUE | FALSE | Higher protein -> higher risk | | | Not in direction-concordant set | Not applicable (gene not in direction-concordant set) |
| GCST90274792 | GDNF | HFrEFmeta | 2 | | | | | | | FALSE | FALSE | | | | Not in direction-concordant set | Not applicable (n_iv<3; panel-wide MR not performed) |
| GCST90274793 | HGF | HFrEFmeta | 1 | | | | | | | FALSE | FALSE | | | | Not in direction-concordant set | Not applicable (n_iv<3; panel-wide MR not performed) |
| GCST90274794 | IFNG | HFrEFmeta | 0 | | | | | | | FALSE | FALSE | | | | Not in direction-concordant set | Not applicable (n_iv<3; panel-wide MR not performed) |
| GCST90274795 | IL10 | HFrEFmeta | 1 | | | | | | | FALSE | FALSE | | | | Not in direction-concordant set | Not applicable (n_iv<3; panel-wide MR not performed) |
| GCST90274796 | IL10RA | HFrEFmeta | 0 | | | | | | | FALSE | FALSE | | | | Not in direction-concordant set | Not applicable (n_iv<3; panel-wide MR not performed) |
| GCST90274797 | IL10RB | HFrEFmeta | 2 | | | | | | | FALSE | FALSE | | | | Not in direction-concordant set | Not applicable (n_iv<3; panel-wide MR not performed) |
| GCST90274798 | IL12B | HFrEFmeta | 8 | -0.02377 | 0.0220811715278627 | 0.2818 | 0.935-1.020 | 0.7865 | 8 | TRUE | FALSE | Higher protein -> lower risk | | | Not in direction-concordant set | Not applicable (gene not in direction-concordant set) |
| GCST90274799 | IL13 | HFrEFmeta | 1 | | | | | | | FALSE | FALSE | | | | Not in direction-concordant set | Not applicable (n_iv<3; panel-wide MR not performed) |
| GCST90274800 | IL15RA | HFrEFmeta | 1 | | | | | | | FALSE | FALSE | | -1 | primary | down (myocardial down-regulation) | Not applicable (n_iv<3; panel-wide MR not performed) |
| GCST90274801 | IL17A | HFrEFmeta | 0 | | | | | | | FALSE | FALSE | | | | Not in direction-concordant set | Not applicable (n_iv<3; panel-wide MR not performed) |
| GCST90274802 | IL17C | HFrEFmeta | 1 | | | | | | | FALSE | FALSE | | | | Not in direction-concordant set | Not applicable (n_iv<3; panel-wide MR not performed) |
| GCST90274803 | IL18 | HFrEFmeta | 1 | | | | | | | FALSE | FALSE | | | | Not in direction-concordant set | Not applicable (n_iv<3; panel-wide MR not performed) |
| GCST90274804 | IL18R1 | HFrEFmeta | 2 | | | | | | | FALSE | FALSE | | -1 | primary | down (myocardial down-regulation) | Not applicable (n_iv<3; panel-wide MR not performed) |
| GCST90274805 | IL1A | HFrEFmeta | 1 | | | | | | | FALSE | FALSE | | | | Not in direction-concordant set | Not applicable (n_iv<3; panel-wide MR not performed) |
| GCST90274806 | IL2 | HFrEFmeta | 0 | | | | | | | FALSE | FALSE | | | | Not in direction-concordant set | Not applicable (n_iv<3; panel-wide MR not performed) |
| GCST90274807 | IL20 | HFrEFmeta | 0 | | | | | | | FALSE | FALSE | | | | Not in direction-concordant set | Not applicable (n_iv<3; panel-wide MR not performed) |
| GCST90274808 | IL20RA | HFrEFmeta | 1 | | | | | | | FALSE | FALSE | | | | Not in direction-concordant set | Not applicable (n_iv<3; panel-wide MR not performed) |
| GCST90274809 | IL22RA1 | HFrEFmeta | 0 | | | | | | | FALSE | FALSE | | | | Not in direction-concordant set | Not applicable (n_iv<3; panel-wide MR not performed) |
| GCST90274810 | IL24 | HFrEFmeta | 0 | | | | | | | FALSE | FALSE | | | | Not in direction-concordant set | Not applicable (n_iv<3; panel-wide MR not performed) |

| gcst | protein | outcome | n_iv | mr_beta | mr_se | mr_p | mr_OR_95CI | mr_FDR | mr_n_iv | mr_analyzed | significant | mr_direction | robust_direction_sign | robust_gene_matched | robust_direction | concordance |
|---|---|---|---|---|---|---|---|---|---|---|---|---|---|---|---|---|
| GCST90274811 | IL2RB | HFrEFmeta | 0 | | | | | | | FALSE | FALSE | | | | Not in direction-concordant set | Not applicable (n_iv<3; panel-wide MR not performed) |
| GCST90274812 | IL33 | HFrEFmeta | 0 | | | | | | | FALSE | FALSE | | | | Not in direction-concordant set | Not applicable (n_iv<3; panel-wide MR not performed) |
| GCST90274813 | IL4 | HFrEFmeta | 0 | | | | | | | FALSE | FALSE | | | | Not in direction-concordant set | Not applicable (n_iv<3; panel-wide MR not performed) |
| GCST90274814 | IL5 | HFrEFmeta | 0 | | | | | | | FALSE | FALSE | | | | Not in direction-concordant set | Not applicable (n_iv<3; panel-wide MR not performed) |
| GCST90274815 | IL6 | HFrEFmeta | 1 | | | | | | | FALSE | FALSE | | | | Not in direction-concordant set | Not applicable (n_iv<3; panel-wide MR not performed) |
| GCST90274816 | IL7 | HFrEFmeta | 0 | | | | | | | FALSE | FALSE | | | | Not in direction-concordant set | Not applicable (n_iv<3; panel-wide MR not performed) |
| GCST90274833 | KITLG | HFrEFmeta | 8 | 0.03297 | 0.0380057092446918 | 0.3857 | 0.959-1.113 | 0.7865 | 8 | TRUE | FALSE | Higher protein -> higher risk | | | Not in direction-concordant set | Not applicable (gene not in direction-concordant set) |
| GCST90274819 | LIF | HFrEFmeta | 0 | | | | | | | FALSE | FALSE | | | | Not in direction-concordant set | Not applicable (n_iv<3; panel-wide MR not performed) |
| GCST90274820 | LIFR | HFrEFmeta | 1 | | | | | | | FALSE | FALSE | | -1 | primary | down (myocardial down-regulation) | Not applicable (n_iv<3; panel-wide MR not performed) |
| GCST90274840 | LTA | HFrEFmeta | 2 | | | | | | | FALSE | FALSE | | | | Not in direction-concordant set | Not applicable (n_iv<3; panel-wide MR not performed) |
| GCST90274826 | MMP1 | HFrEFmeta | 4 | -0.01704 | 0.0620186019815671 | 0.7835 | 0.871-1.110 | 0.9434 | 4 | TRUE | FALSE | Higher protein -> lower risk | | | Not in direction-concordant set | Not applicable (gene not in direction-concordant set) |
| GCST90274827 | MMP10 | HFrEFmeta | 0 | | | | | | | FALSE | FALSE | | | | Not in direction-concordant set | Not applicable (n_iv<3; panel-wide MR not performed) |
| GCST90274762 | NGF | HFrEFmeta | 0 | | | | | | | FALSE | FALSE | | -1 | primary | down (myocardial down-regulation) | Not applicable (n_iv<3; panel-wide MR not performed) |
| GCST90274828 | NRTN | HFrEFmeta | 0 | | | | | | | FALSE | FALSE | | | | Not in direction-concordant set | Not applicable (n_iv<3; panel-wide MR not performed) |
| GCST90274829 | NTF3 | HFrEFmeta | 1 | | | | | | | FALSE | FALSE | | | | Not in direction-concordant set | Not applicable (n_iv<3; panel-wide MR not performed) |
| GCST90274831 | OSM | HFrEFmeta | 3 | -0.01835 | 0.0619356480897767 | 0.7671 | 0.870-1.109 | 0.9434 | 3 | TRUE | FALSE | Higher protein -> lower risk | | | Not in direction-concordant set | Not applicable (gene not in direction-concordant set) |
| GCST90274847 | PLAU | HFrEFmeta | 4 | -0.03183 | 0.0584365129772206 | 0.5859 | 0.864-1.086 | 0.9434 | 4 | TRUE | FALSE | Higher protein -> lower risk | | | Not in direction-concordant set | Not applicable (gene not in direction-concordant set) |
| GCST90274786 | S100A12 | HFrEFmeta | 2 | | | | | | | FALSE | FALSE | | | | Not in direction-concordant set | Not applicable (n_iv<3; panel-wide MR not performed) |
| GCST90274834 | SIRT2 | HFrEFmeta | 0 | | | | | | | FALSE | FALSE | | | | Not in direction-concordant set | Not applicable (n_iv<3; panel-wide MR not performed) |
| GCST90274835 | SLAMF1 | HFrEFmeta | 4 | 0.0231 | 0.0490418634514689 | 0.6376 | 0.930-1.127 | 0.9434 | 4 | TRUE | FALSE | Higher protein -> higher risk | | | Not in direction-concordant set | Not applicable (gene not in direction-concordant set) |
| GCST90274837 | STAMBP | HFrEFmeta | 0 | | | | | | | FALSE | FALSE | | | | Not in direction-concordant set | Not applicable (n_iv<3; panel-wide MR not performed) |
| GCST90274836 | SULT1A1 | HFrEFmeta | 3 | -0.01471 | 0.0400340646129742 | 0.7133 | 0.911-1.066 | 0.9434 | 3 | TRUE | FALSE | Higher protein -> lower risk | | | Not in direction-concordant set | Not applicable (gene not in direction-concordant set) |
| GCST90274838 | TGFA | HFrEFmeta | 1 | | | | | | | FALSE | FALSE | | | | Not in direction-concordant set | Not applicable (n_iv<3; panel-wide MR not performed) |
| GCST90274818 | TGFB1 | HFrEFmeta | 0 | | | | | | | FALSE | FALSE | | | | Not in direction-concordant set | Not applicable (n_iv<3; panel-wide MR not performed) |
| GCST90274839 | TNF | HFrEFmeta | 0 | | | | | | | FALSE | FALSE | | | | Not in direction-concordant set | Not applicable (n_iv<3; panel-wide MR not performed) |
| GCST90274830 | TNFRSF11B | HFrEFmeta | 1 | | | | | | | FALSE | FALSE | | | | Not in direction-concordant set | Not applicable (n_iv<3; panel-wide MR not performed) |
| GCST90274841 | TNFRSF9 | HFrEFmeta | 2 | | | | | | | FALSE | FALSE | | | | Not in direction-concordant set | Not applicable (n_iv<3; panel-wide MR not performed) |
| GCST90274843 | TNFSF10 | HFrEFmeta | 3 | 0.009288 | 0.070748855827402 | 0.8956 | 0.879-1.159 | 0.9434 | 3 | TRUE | FALSE | Higher protein -> higher risk | | | Not in direction-concordant set | Not applicable (gene not in direction-concordant set) |
| GCST90274844 | TNFSF11 | HFrEFmeta | 3 | 0.0542 | 0.0563230599594897 | 0.3359 | 0.945-1.179 | 0.7865 | 3 | TRUE | FALSE | Higher protein -> higher risk | | | Not in direction-concordant set | Not applicable (gene not in direction-concordant set) |
| GCST90274846 | TNFSF12 | HFrEFmeta | 3 | -0.1754 | 0.190394946091792 | 0.3569 | 0.578-1.219 | 0.7865 | 3 | TRUE | FALSE | Higher protein -> lower risk | | | Not in direction-concordant set | Not applicable (gene not in direction-concordant set) |
| GCST90274842 | TNFSF14 | HFrEFmeta | 1 | | | | | | | FALSE | FALSE | | | | Not in direction-concordant set | Not applicable (n_iv<3; panel-wide MR not performed) |
| GCST90274845 | TSLP | HFrEFmeta | 0 | | | | | | | FALSE | FALSE | | | | Not in direction-concordant set | Not applicable (n_iv<3; panel-wide MR not performed) |
| GCST90274848 | VEGFA | HFrEFmeta | 1 | | | | | | | FALSE | FALSE | | | | Not in direction-concordant set | Not applicable (n_iv<3; panel-wide MR not performed) |

### STROBE-MR Checklist

Manuscript: Myocardial inflammatory signatures in HFpEF: cross-cohort consistency and Mendelian randomization evidence

Version: v1.7, 10 December 2026

Checklist standard: Skrivankova et al., JAMA 2021 (manuscript reference 20)

Section references correspond to the v1.7 manuscript (Methods 2.1–2.8; Results 3.1–3.7).

| Item | Recommendation | Location and implementation |
| --- | --- | --- |
| 1 | Indicate the Mendelian randomization design in the title or abstract. | Title and Abstract (Methods) identify Mendelian randomization. |
| 2 | Explain the scientific background and rationale for MR. | Background, paragraphs 2–4: transcriptomic associations cannot establish whether circulating inflammatory proteins are causal; MR provides an independent genetic evidence layer. |
| 3 | State specific objectives and prespecified causal hypotheses. | End of Background; Methods 2.6: bidirectional associations of 91 circulating inflammatory proteins with HFpEF, with HFrEF as a phenotypic comparator. |
| 4 | Describe study design and data sources. | Methods 2.1 and Table 1: three transcriptomic datasets from two independent patient sources; SCALLOP Olink Target 96 Inflammation pQTL GWAS; HFpEF trans-ethnic, Biobank Japan HFpEF and HFrEF outcomes. |
| 5 | Present key elements of the design in relation to MR assumptions. | Methods 2.6: relevance (F >=10), linkage-disequilibrium clumping, allele harmonization, sensitivity estimators and reverse MR. Discussion addresses residual pleiotropy, weak instruments and population limitations. |
| 6 | Give details of data sources and how data were obtained. | Methods 2.1 and Availability of data and materials: Olink accessions GCST90274758-GCST90274848; outcomes GCST90654629, GCST90668011 and GCST90654628; public transcriptomic sources and ScienceDB code/result DOI. These are secondary analyses of published data, not new recruitment. |
| 7 | Describe possible biases. | Results 3.1 and Discussion: donor versus CABG surgical controls, patient overlap, unequal power, ancestry overlap, weak instruments and outcome-panel coverage. Bidirectional MR and multiple estimators assess, but cannot eliminate, bias. |
| 8 | Detail exposure assessment. | Methods 2.1 and 2.6: 91 circulating proteins measured using the Olink Target 96 Inflammation panel in European-ancestry SCALLOP GWAS |

| | | |
|---|---|---|
| | | (approximately 14,734 participants); instruments at P <5 x 10-8, with a prespecified P <1 x 10-5 sensitivity threshold. |
| 9 | Detail outcome assessment. | Methods 2.1 and Table 1: HFpEF trans-ethnic meta-analysis (26,743 cases/456,520 controls), Biobank Japan HFpEF (7,154/197,577), and HFrEF meta-analysis; definitions were inherited from contributing GWAS [21]. |
| 10 | Explain treatment of confounding and collider bias. | Methods 2.6: MR design, LD-independent instruments, allele alignment and sensitivity estimators. Discussion explicitly retains residual horizontal pleiotropy, population stratification and selection as possible biases; no claim of complete confounder removal is made. |
| 11 | Describe study size and statistical power. | Methods 2.8 and Results 3.6: effective sample sizes, R2 scenarios and protein-specific F-derived R2; median 67% power at OR 1.10 and approximately 80% at OR 1.12 for typically instrumented proteins. |
| 12 | Describe instrument selection, harmonization and main estimator. | Methods 2.6: OpenGWAS LD clumping (r2 <0.001, 10 Mb), rsID matching across GRCh37/GRCh38, custom effect-allele harmonization, ambiguous palindromic exclusion, no LD proxy retrieval; Panel-wide forward and relaxed-threshold reverse MR required >=3 instruments and used IVW random-effects; no panel-wide estimates were produced below this threshold. Wald ratio/fixed-effect IVW for one or two instruments were reserved for cis-pQTL drug-target analyses. Estimation used MendelianRandomization 0.10.0. |
| 13 | Describe additional analyses. | Methods 2.6–2.8: relaxed-threshold and reverse MR, MR-Egger/weighted median/mode, leave-one-out, nine-candidate colocalization and selected cis-pQTL drug-target MR. |
| 14 | Describe assumption diagnostics. | Methods 2.6: F statistics, Cochran Q, MR-Egger intercept, I2GX and leave-one-out where estimable. Full diagnostics are supplied in Supplementary Table S4. |
| 15 | Report numbers of individuals and instruments. | Table 1; Results 3.6: stringent-threshold distributions were 26/39/26 proteins with >=3/1–2/0 instruments for trans-ethnic HFpEF, 31/38/22 for Biobank Japan and 26/39/26 for HFrEF. Reverse MR had only two stringent independent variants and used 29 relaxed-threshold |

| | | |
| --- | --- | --- |
| | | instruments. |
| 16 | Report causal estimates with precision. | Results 3.6–3.7 report principal estimates, confidence intervals/P values and FDR for nominated signals; complete forward, sensitivity and reverse estimates are in Supplementary Table S4. |
| 17 | Report diagnostics for instrumental-variable validity. | Supplementary Table S4 contains estimator and diagnostic outputs. Results 3.6 emphasizes that no forward or reverse protein-HFpEF association survived FDR correction; low instrument counts limit some diagnostics. |
| 18 | Report additional analyses. | Results 3.6: CX3CL1 FDR 0.378/0.123 and relaxed-threshold IL20 FDR 0.226/0.418. Results 3.7: CD6 supports exposure-only signal; FGF5 is below PP.H4 >0.75; seven candidates are unassessable because exposure-signal variants are absent from matched outcome data. Drug-target estimates are oriented to higher protein levels. |
| 19 | Summarize key results with reference to objectives. | Discussion paragraphs 1–3: heterogeneous transcription, no FDR-significant protein-HFpEF associations, and explicit non-confirmation of nominal signals. |
| 20 | Discuss limitations, bias and imprecision. | Discussion limitations paragraph: one unavailable DEE2 control, non-independent patient/ancestry strata, unequal cohort power, cell-type resolution limits, weak instruments, relaxed reverse-MR threshold, non-comprehensive candidate colocalization and seven coverage failures. |
| 21 | Discuss generalizability. | Discussion: two independent myocardial patient sources and ancestry-stratified genetic analyses; restrictions include RV-only single-nucleus data, European exposure GWAS, partial Biobank Japan overlap, and circulating rather than myocardial protein measurements. |
| 22 | Give funding source and funder role. | Declarations—Funding: Tianshan Yingcai Program (TSYC202401B023); the funder had no role in study design, analysis, interpretation or manuscript preparation. |
| 23 | Provide availability of data, code and materials. | Declarations—Availability of data and materials: public source repositories, ScienceDB DOI 10.57760/sciencedb.01b9e and CSTR 31253.11.sciencedb.01b9e. The v1.7 package contains analysis scripts and Supplementary Tables S1–S6. |

### Scope disclosures for reviewers

- Colocalization was restricted to nine proteins nominated by relaxed-threshold forward MR plus selected drug-target loci; it was not a comprehensive 91-protein colocalization screen.
- No shared-locus support at an evaluable candidate is not equivalent to excluding causality. Seven candidates could not be interpreted because low-frequency pQTL signals were not covered in the matched outcome GWAS.
- Drug-target MR estimates genetically predicted higher circulating protein levels. They are not direct simulations of pharmacological inhibition and cannot explain clinical-trial failure.
- No new experimental validation or eQTL fine-mapping was performed.
